# Family-Based Mendelian Randomization Study Across 28 UK Biobank Phenotypes

**DOI:** 10.64898/2026.12.23.26371072

**Authors:** Jia-Hao Mai, Jun-Da Yu, Si-Qi Zeng, Jin-Hao Guo, Shun Zhang, Qiu-Wen Zhu, Ji-Yuan Zhou

## Abstract

**Background:** Family-based genome-wide association studies separate offspring direct from parental indirect genetic associations. We applied Mendelian randomization based on constrained maximum likelihood for families with model averaging (MRcML-Family-MA) to 756 ordered exposure–outcome pairs across 28 UK Biobank phenotypes. We used the European reference panel from Phase 3 of the 1000 Genomes Project to prune variants in linkage disequilibrium. We compared instrumental variable (IV) retention, estimate availability, and directional agreement with conventional offspring-only Mendelian randomization estimators at two IV selection thresholds (*P* value < 5 × 10*^−^*^6^ and *P* value < 5 × 10*^−^*^8^). We used a post hoc rule to prioritize significant estimates for interpretation. We retained estimates when the goodness-of-fit (GoF) test did not reject the candidate model or, after rejection, when data perturbation (DP) yielded a significant estimate in the same direction.

**Results:** Of 756 pairs, 717 (94.8%) yielded usable MRcML-Family-MA estimates at *P* value < 5 × 10*^−^*^6^ and 216 (28.6%) at *P* value < 5 × 10*^−^*^8^. After Bonferroni correction for 1,512 tests per method, MRcML-Family-MA identified 38 and 10 pairs, respectively, with nine in common. Of the 39 distinct pairs, 15 also reached significance with a conventional estimator. The GoF test rejected 17 of 48 candidates. Four associations remained significant after DP, all at *P* value < 5 × 10*^−^*^6^. Estimates were positive in both directions between systolic and diastolic blood pressure and negative for height on body mass index (BMI) and forced expiratory volume in 1 second on asthma. We prioritized 32 distinct pairs, three of which qualified at both thresholds.

**Conclusions:** The three associations that met the prioritization criteria at both thresholds were BMI with self-rated health, height with non-high-density lipoprotein (non-HDL) cholesterol and non-HDL cholesterol with morningness. Independent family-based studies with separate samples for IV selection and estimation are needed to assess these potential causal effects.

## 1 Background

Mendelian randomization (MR) uses genetic variants as instrumental variables (IVs) to evaluate causal relationships between exposures and health, behavioral or socioeconomic outcomes [1, 2]. Conventional MR analyses predominantly rely on summary statistics from population-based genome-wide association studies (GWAS) of unrelated individuals and have been widely applied to cardiometabolic, anthropometric, respiratory and socioeconomic traits [3–7]. However, population-based GWAS estimates can absorb non-direct genetic signals arising from residual population stratification, cross-trait assortative mating and indirect genetic effects from parents and other relatives, often termed dynastic effects or genetic nurture [8–12]. When these familial or population-level processes affect both the exposure and the outcome, genetic IVs can violate the independence and exclusion restriction assumptions of MR [2]. This bias is pronounced for behavioral, socioeconomic and anthropometric traits such as height, intelligence and educational attainment, where population stratification, indirect genetic effects and assortative mating can inflate genetic associations and correlations [9–11, 13–15].

Family-based GWAS (FGWAS) mitigate these biases by comparing alleles transmitted to offspring against parental genotypes to separate offspring direct genetic effects from parental indirect genetic effects [8, 9, 16]. Early family-based MR studies were constrained by the modest sample sizes of genotyped parent–offspring trios and sibling cohorts, which reduced the number of IVs and statistical power [9, 16]. Recent advances in Mendelian imputation of missing parental genotypes and unified family-based association estimators have increased the precision and effective sample size of estimates for direct genetic effects [12, 17]. In particular, the FGWAS summary statistics of Guan et al. [17] distributed by the Social Science Genetic Association Consortium (SSGAC) provide joint summary statistics for offspring direct, paternal and maternal genetic associations across anthropometric, cardiometabolic, respiratory, behavioral, reproductive and socioeconomic phenotypes.

With these summary statistics available, conventional offspring-only MR estimators, namely the fixed-effect inverse-variance weighted (IVW) method, debiased inverse-variance weighted (dIVW) method, MR-Egger and the weighted median estimator, can be applied directly to the offspring direct genetic associations [18–21]. Yet doing so discards the paternal and maternal genetic associations and ignores the sampling correlation structure within families. In addition, separating direct from indirect genetic effects does not eliminate horizontal pleiotropy, in which a variant influences the outcome through pathways independent of the exposure [22, 23]; whereas MR-Egger and the weighted median estimator accommodate pleiotropy under specific assumptions, IVW and dIVW do not. To address both family structure and horizontal pleiotropy, Mendelian randomization based on constrained maximum likelihood for families with model averaging (MRcML-Family-MA) jointly models the offspring direct, paternal and maternal genetic associations with both the exposure and the outcome [24]. Building on MR-cML [23], MRcML-Family-MA imposes separate validity constraints for the offspring component and the parental effect block, combines eligible candidate models using weights from a modified Bayesian information criterion (BIC; hereafter modified BIC) and checks convergence and agreement among candidate models. A data-perturbation (DP) goodness-of-fit (GoF) test further evaluates model specification for the eligible candidate with the lowest modified BIC [23, 24].

Despite these methodological advantages, Mai et al. illustrated MRcML-Family-MA only in selected UK Biobank applications, including height and body mass index (BMI) [24]. Broader phenome-wide MR scans in UK Biobank have instead relied on population-based GWAS to compare a selected exposure with many outcomes, as in the BMI scan by Millard et al. [25]. Extending family-based MR systematically across many phenotype pairs is constrained by the smaller effective sample sizes of FGWAS for direct genetic effects compared with large population-based GWAS [16, 17]. A stricter IV selection threshold (*P* value < 5 × 10^−8^) can leave few or no single nucleotide polymorphisms (SNPs). A less stringent selection threshold (*P* value < 5 × 10^−6^) increases IV retention while admitting weaker IVs and increasing susceptibility to winner’s curse when exposure associations are reused for estimation [26, 27]. Sample overlap between the exposure and outcome FGWAS samples can also affect estimates and standard errors [28]. Under these practical constraints, evaluating estimate availability, model fit via the GoF test for the eligible candidate with the lowest modified BIC [23], and concordance with conventional offspring-only MR estimators and prior studies [3, 5, 29–31] is needed to interpret family-based MR across diverse phenotypes.

Here, we applied MRcML-Family-MA to all 756 ordered exposure–outcome pairs across 28 UK Biobank phenotypes using FGWAS summary statistics from the SSGAC [17], following the Strengthening the Reporting of Observational Studies in Epidemiology using Mendelian Randomization recommendations [32]. At both selection thresholds (*P* value < 5 × 10^−6^ and *P* value < 5 × 10^−8^), we compared IV retention, estimate availability and effect direction, assessed GoF test status for Bonferroni-significant MRcML-Family-MA estimates, and evaluated MRcML-Family-MA against IVW, dIVW, MR-Egger and the weighted median estimator using the same SNPs [18–21]. We highlighted the 42 exposure–outcome pairs that were significant after Bonferroni correction (*P* value < 0.05/1,512) in at least one method at either selection threshold, and summarized prior MR and epidemiological evidence for the 39 distinct pairs in which MRcML-Family-MA reached Bonferroni significance at one or both selection thresholds. We used the GoF and DP results to prioritize pairs for interpretation.

## 2 Methods

Figure 1 outlines the analysis of 28 UK Biobank phenotypes. We screened offspring direct genetic associations with each exposure at the less stringent selection threshold, pruned SNPs for linkage disequilibrium (LD), and applied the stricter selection threshold to the pruned set. After allele harmonization for each ordered pair, MRcML-Family-MA and the four conventional offspring-only MR estimators used the same SNPs at each selection threshold. We summarized GoF results for Bonferroni-significant MRcML-Family-MA estimates. Detailed quality-control criteria, model settings and estimator specifications are provided in Additional file 1 (Supplementary Notes 1–4).

**Figure 1:**
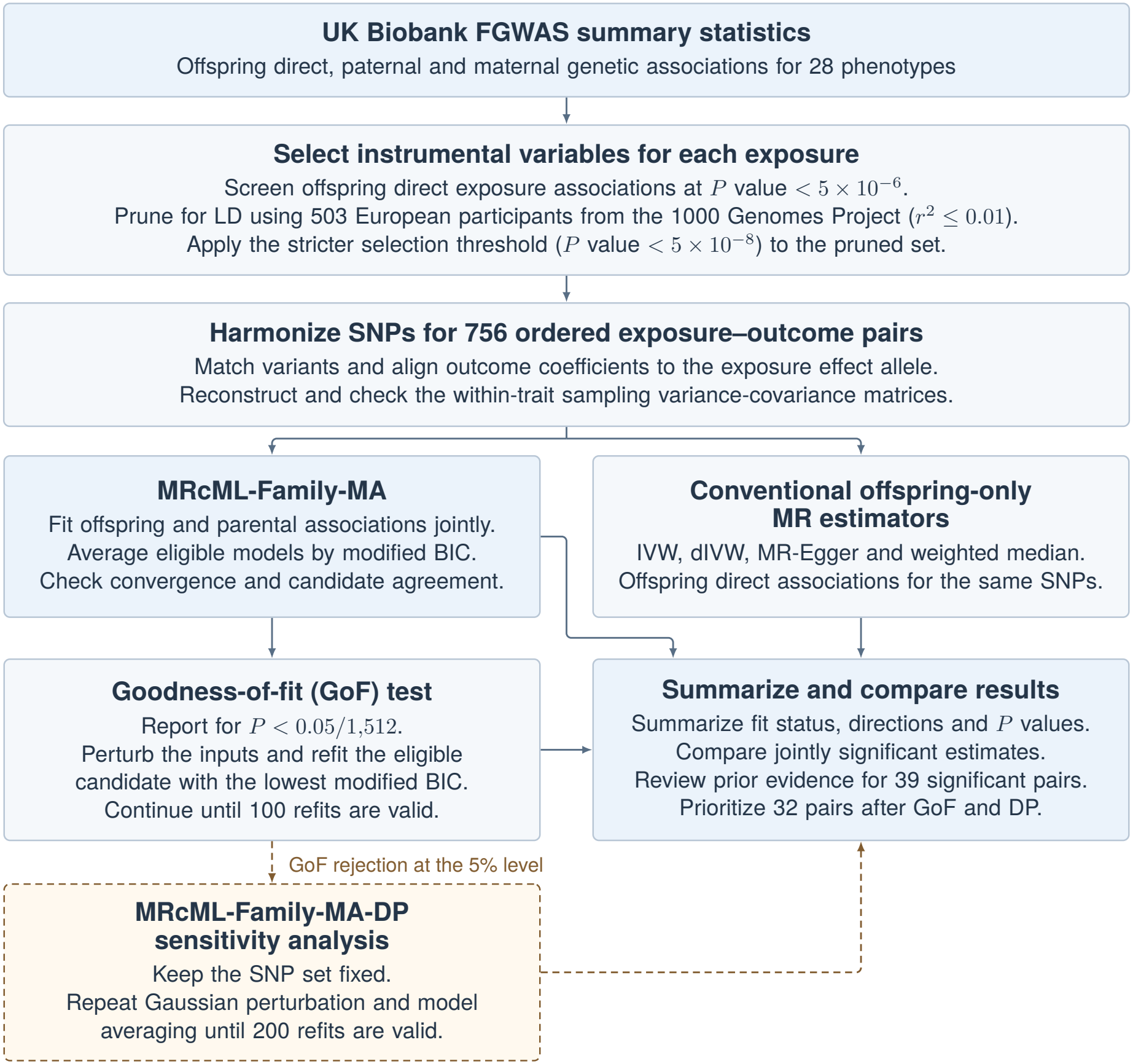
Analysis workflow for 756 ordered pairs of 28 UK Biobank phenotypes. SNPs are screened on offspring direct genetic associations with each exposure at *P* value < 5 × 10^−6^, pruned for LD using the 1000 Genomes European reference panel in PLINK 2 (*r*^2^ *≤* 0.01), and screened at *P* value < 5 × 10^−8^. All methods use the same SNPs within each selection threshold. The GoF test applies to the eligible candidate with the lowest modified BIC for Bonferroni-significant MRcML-Family-MA estimates (100 valid refits per analysis). The dashed arrow leads to the DP sensitivity analysis (MRcML-Family-MA-DP) when the GoF test rejects the candidate at the 5% level (Gaussian draws until 200 valid refits). We prioritized pairs at either threshold if the candidate was not rejected or if the DP estimate after rejection agreed in sign and reached *P* value < 0.05/1,512.

### 2.1 Data source and instrumental variable screening

We used the extended UK Biobank FGWAS summary statistics distributed by the SSGAC for 28 phenotypes across anthropometric, cardiometabolic, respiratory, behavioral, reproductive and socioeconomic domains [17]. Each phenotype served as the exposure for the other 27, yielding 756 ordered pairs (Figure 2 and Additional file 2, Figures S1–S3).

**Figure 2:**
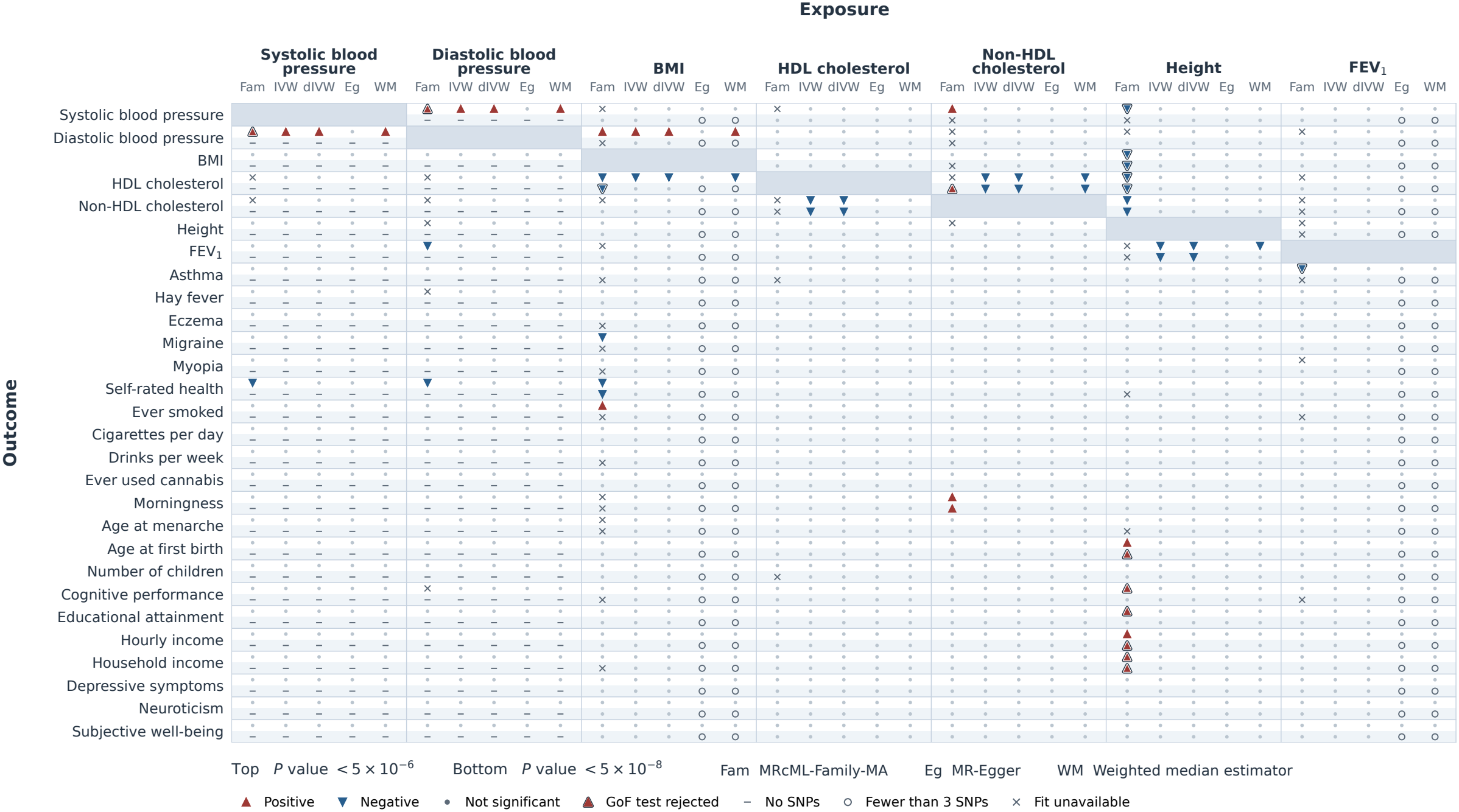
Comparison of estimates for systolic and diastolic BP, BMI, HDL and non-HDL cholesterol, height and FEV_1_ as exposures. Columns represent exposures and rows represent outcomes. Each cell shows, from left to right, MRcML-Family-MA (Fam), IVW, dIVW, MR-Egger (Eg) and the weighted median estimator (WM). The upper row uses *P* value < 5 × 10^−6^ and the shaded lower row uses *P* value < 5 × 10^−8^. Red upward and blue downward triangles indicate positive and negative estimates reaching *P* value < 0.05/1,512. Gray dots indicate usable estimates that did not reach the cutoff. A double outline denotes GoF rejection. Dashes denote zero retained SNPs, open circles denote insufficient SNPs for MR-Egger or the weighted median estimator, crosses denote unavailable fits, and self-pairs are blank.

For each exposure, we filtered SNPs for allele and summary-statistic quality, screened offspring direct genetic associations at *P* value < 5 × 10^−6^, pruned for LD in PLINK 2 (*r*^2^ *≤* 0.01) using the 503 European participants in Phase 3 of the 1000 Genomes Project as the reference population [33], and applied *P* value < 5 × 10^−8^ to the pruned set (Additional file 1, Supplementary Note 1: Data source and instrumental variable screening). We label the two IV sets by their two-sided selection thresholds of *P* value < 5 × 10^−6^ and *P* value < 5 × 10^−8^ (Additional file 3, Tables S1–S756). PLINK 2 computed squared correlations between unphased genotypes within each chromosome. We considered SNPs in order of increasing exposure *P* value and retained each SNP only if its *r*^2^ with every previously retained SNP on that chromosome was at most 0.01.

### 2.2 Allele harmonization and MRcML-Family-MA estimation

We harmonized exposure and outcome SNPs, reconstructed within-trait sampling variance-covariance matrices, and retained variants passing quality control for both traits (Additional file 3, Tables S1–S756). We fitted MRcML-Family-MA [24] for each ordered pair and selection threshold on the released FGWAS phenotype scales. All MR effect estimates are expressed on these released phenotype scales; see Guan et al. [17] for detailed phenotype definitions, coding, transformations and scales. Fits that failed convergence or agreement checks among candidate models were marked unavailable (Additional file 1, Supplementary Note 2: Allele harmonization and family-based Mendelian randomization estimation). We applied the Bonferroni correction separately within each method across 756 ordered pairs and two IV selection thresholds (1,512 tests). We report associations with two-sided *P* value < 0.05/1,512 (approximately 3.31 × 10^−5^). We give unadjusted two-sided *P* values alongside Bonferroni-adjusted confidence intervals (CIs) with a per-comparison confidence level of 100(1 *−* 0.05/1,512)% (approximately 99.9967%). For MRcML-Family-MA, we used Wald intervals based on the model-averaged standard error.

### 2.3 Conventional offspring-only Mendelian randomization estimators

We applied IVW, dIVW, MR-Egger and the weighted median estimator to the offspring direct genetic associations for the same SNPs used by MRcML-Family-MA [18–21], with MR-Egger and the weighted median estimator requiring at least three SNPs (Additional file 1, Supplementary Note 3: Conventional offspring-only Mendelian randomization estimators). We compared signs when both MRcML-Family-MA and the comparator reached *P* value < 0.05/1,512 for the same pair at the same selection threshold.

For each method, we counted ordered exposure–outcome pairs with usable estimates reaching *P* value < 0.05/1,512. We compared these sets separately at each IV selection threshold and then combined the two sets for each method, counting each pair once if it met the criterion at either threshold. We treated reciprocal pairs as distinct and assessed overlap regardless of effect direction.

### 2.4 Goodness-of-fit test and data-perturbation sensitivity analysis

We report the GoF test for the eligible candidate with the lowest modified BIC for each Bonferroni-significant MRcML-Family-MA estimate [23, 24]. For each candidate, we held the SNP set and validity counts fixed and continued Gaussian perturbation until we obtained 100 valid refits. We used a 5% significance level for this diagnostic test.

For analyses in which the GoF test rejected the candidate, we performed a DP sensitivity analysis using MRcML-Family-MA-DP on the same SNPs [23, 24]. We repeated Gaussian perturbation and model averaging until we obtained 200 valid refits per analysis. We used the mean and sample standard deviation of the 200 estimates as the DP estimate and its standard error, respectively. We applied the same Bonferroni cutoff and displayed all follow-up estimates alongside the corresponding primary results (Figure 1; Additional file 1, Supplementary Note 4: Goodness-of-fit test and data perturbation).

### 2.5 Prioritization of associations for interpretation

We applied a post hoc rule to Bonferroni-significant MRcML-Family-MA estimates at each IV selection threshold. We prioritized an estimate if the GoF test did not reject the candidate or if, after rejection, the DP estimate agreed in sign and reached *P* value < 0.05/1,512. We prioritized an ordered pair if it qualified at either threshold and counted it once. We compared significant MRcML-Family-MA pairs with the studies reviewed where relevant evidence was available and focused the interpretation of potential causal effects on the prioritized subset.

### 2.6 Software and implementation

We used PLINK 2 (v2.0.0-b.1.4) [33] to calculate LD and Python with NumPy, pandas and SciPy for allele harmonization and within-trait covariance reconstruction. We used the Python implementation of MRcML-Family-MA [24] for the primary analysis, the GoF test and the MRcML-Family-MA-DP sensitivity analysis. We called R 4.4.1 from Python via Rscript and used the MendelianRandomization package (version 0.10.0) to fit fixed-effect IVW, dIVW, MR-Egger and the weighted median estimator with mr_ivw, mr_divw, mr_egger and mr_median, respectively.

## 3 Results

### 3.1 Instrument retention and availability of MRcML-Family-MA estimates

Pair-level estimates and reporting statuses for all 756 ordered exposure–outcome pairs across both selection thresholds and all five MR methods (7,560 records in total, including usable estimates regardless of statistical significance, fits marked unavailable, and records with no or insufficient SNPs) are provided in Additional file 4. Figure 2 and Additional file 2, Figures S1–S3 visualize fit status, effect direction and Bonferroni significance across the five MR methods, with GoF test rejection indicators for the eligible MRcML-Family-MA candidate with the lowest modified BIC. Additional file 3, Table S757 summarizes MRcML-Family-MA fit availability across selection thresholds.

At *P* value < 5 × 10^−6^, each of the 756 pairs retained 2 to 74 SNPs. MRcML-Family-MA yielded usable estimates for 717 pairs (94.8%). The other 39 fits failed the convergence or agreement checks. At *P* value < 5 × 10^−8^, 19 exposures retained no SNPs, accounting for 513 pairs (67.9%). The remaining nine exposures retained 1 to 30 SNPs per pair. Of these 243 pairs, 216 yielded usable estimates (28.6% of all 756 pairs) and 27 had unavailable fits. In total, 199 pairs yielded usable estimates at both thresholds, 518 only at *P* value < 5 × 10^−6^, 17 only at *P* value < 5 × 10^−8^ and 22 at neither threshold.

### 3.2 Phenotype-group associations across all five Mendelian randomization methods

MRcML-Family-MA identified 38 pairs at *P* value < 5 × 10^−6^ and 10 at *P* value < 5 × 10^−8^ (Table 1). Nine pairs reached *P* value < 0.05/1,512 at both thresholds, with the same sign in each analysis. Across 5,508 Gaussian draws, 4,800 GoF refits were valid, giving 100 per analysis. The GoF test rejected 10 of 38 candidates at *P* value < 5 × 10^−6^ and seven of ten at *P* value < 5 × 10^−8^. The 17 DP analyses each required 227 to 1,396 attempts to obtain 200 valid refits (Additional file 5). Sixteen DP estimates agreed in sign with their primary estimates. Thirteen adjusted DP intervals included zero.

**Table 1:** GoF and DP results for the 39 ordered pairs reaching *P* value < 0.05/1,512 with MRcML-Family-MA. Each entry refers to the eligible candidate with the lowest modified BIC. A dash indicates that the pair did not reach the Bonferroni cutoff at that threshold. Each GoF test used 100 valid refits. Asterisks mark DP estimates reaching the same Bonferroni cutoff after GoF rejection. We prioritized pairs with a non-rejected candidate or a starred entry at either threshold.

|  |  | Fit and GoF test status |  |
| Exposure | Outcome | *P* value < 5 × 10<sup>-6</sup> | *P* value < 5 × 10<sup>-8</sup> |
|---|---|---|---|
| *Reached P value* < 0.05/1,512 *at both selection thresholds (9 pairs)* |  |  |  |
| BMI | HDL cholesterol | Not rejected | Rejected |
| BMI | Self-rated health | Not rejected | Not rejected |
| Height | Age at first birth | Not rejected | Rejected |
| Height | BMI | Rejected<sup>*</sup> | Rejected |
| Height | HDL cholesterol | Rejected | Rejected |
| Height | Hourly income | Not rejected | Rejected |
| Height | Household income | Rejected | Rejected |
| Height | Non-HDL cholesterol | Not rejected | Not rejected |
| Non-HDL cholesterol | Morningness | Not rejected | Not rejected |
| *Reached P value* < 0.05/1,512 *at P value* < 5 × 10<sup>-6</sup> *only (29 pairs)* |  |  |  |
| Age at menarche | BMI | Not rejected | – |
| Asthma | FEV<sub>1</sub> | Not rejected | – |
| Asthma | Household income | Not rejected | – |
| BMI | Diastolic BP | Not rejected | – |
| BMI | Ever smoked | Not rejected | – |
| BMI | Migraine | Not rejected | – |
| Cognitive performance | Educational attainment | Not rejected | – |
| Depressive symptoms | Neuroticism | Not rejected | – |
| Depressive symptoms | Self-rated health | Not rejected | – |
| Depressive symptoms | Subjective well-being | Rejected | – |
| Diastolic BP | FEV<sub>1</sub> | Not rejected | – |
| Diastolic BP | Self-rated health | Not rejected | – |
| Diastolic BP | Systolic BP | Rejected<sup>*</sup> | – |
| Educational attainment | Household income | Not rejected | – |
| FEV<sub>1</sub> | Asthma | Rejected<sup>*</sup> | – |
| Hay fever | Asthma | Not rejected | – |
| Hay fever | FEV<sub>1</sub> | Not rejected | – |
| Height | Cognitive performance | Rejected | – |
| Height | Educational attainment | Rejected | – |
| Height | Systolic BP | Rejected | – |
| Hourly income | Educational attainment | Not rejected | – |
| Household income | Educational attainment | Not rejected | – |
| Household income | Hourly income | Not rejected | – |
| Non-HDL cholesterol | Systolic BP | Not rejected | – |
| Self-rated health | Depressive symptoms | Not rejected | – |
| Self-rated health | Neuroticism | Not rejected | – |
| Subjective well-being | Depressive symptoms | Not rejected | – |
| Systolic BP | Diastolic BP | Rejected<sup>*</sup> | – |
| Systolic BP | Self-rated health | Not rejected | – |
| *Reached P value* < 0.05/1,512 *at P value* < 5 × 10<sup>-8</sup> *only (1 pair)* |  |  |  |
| Non-HDL cholesterol | HDL cholesterol | – | Rejected |

We prioritized 35 of the 48 estimates. The GoF test did not reject 28 candidates at *P* value < 5 × 10^−6^ and three at *P* value < 5 × 10^−8^. Four additional estimates met the DP criterion at *P* value < 5 × 10^−6^. All 32 distinct prioritized pairs qualified at the less stringent threshold. BMI on self-rated health, height on non-high-density lipoprotein (non-HDL) cholesterol and non-HDL cholesterol on morningness qualified at both thresholds. For the other seven of the 39 pairs, the adjusted DP intervals included zero at every threshold with a significant primary estimate (Additional file 3, Table S758).

#### 3.2.1 Group 1: Anthropometric, cardiometabolic and lung traits

This group comprises systolic and diastolic blood pressure (BP), BMI, HDL cholesterol, non-HDL cholesterol, height and forced expiratory volume in 1 second (FEV_1_) (Figure 2). At *P* value < 5 × 10^−6^, MRcML-Family-MA yielded 165 usable estimates for the 189 pairs. Of these, 22 reached *P* value < 0.05/1,512, including nine with height as the exposure. IVW and dIVW each identified seven pairs and the weighted median estimator identified six.

At *P* value < 5 × 10^−8^, five exposures retained SNPs and MRcML-Family-MA yielded 109 usable estimates for 135 pairs. All ten MRcML-Family-MA associations reaching *P* value < 0.05/1,512 at this threshold were in Group 1. Six involved height, two non-HDL cholesterol and two BMI as the exposure. IVW and dIVW each identified three pairs and the weighted median estimator identified one.

#### 3.2.2 Group 2: Respiratory, atopic, pain, vision and general health traits

This group comprises asthma, hay fever, eczema, migraine, myopia, self-rated health and ever smoked (Additional file 2, Figure S1). At *P* value < 5 × 10^−6^, six of 180 usable MRcML-Family-MA estimates reached *P* value < 0.05/1,512. Four involved asthma or hay fever as the exposure and two involved self-rated health. IVW and dIVW each identified self-rated health on depressive symptoms and neuroticism, and asthma on hay fever. The weighted median estimator identified self-rated health on depressive symptoms.

At *P* value < 5 × 10^−8^, only asthma retained SNPs. MRcML-Family-MA yielded 26 usable estimates for the 27 pairs. No method identified a Bonferroni-significant association in this group.

#### 3.2.3 Group 3: Substance-use, chronotype and reproductive traits

This group comprises cigarettes per day, drinks per week, ever used cannabis, morningness, age at menarche, age at first birth and number of children (Additional file 2, Figure S2). At *P* value < 5 × 10^−6^, MRcML-Family-MA yielded 184 usable estimates. Only age at menarche on BMI reached *P* value < 0.05/1,512, and only with MRcML-Family-MA.

At *P* value < 5 × 10^−8^, none of the seven exposures retained any SNPs (all 189 pairs had zero SNPs and zero usable estimates across all five MR methods).

#### 3.2.4 Group 4: Cognitive, socioeconomic and psychological traits

This group comprises cognitive performance, educational attainment, hourly income, household income, depressive symptoms, neuroticism and subjective well-being (Additional file 2, Figure S3). At *P* value < 5 × 10^−6^, nine of 188 usable MRcML-Family-MA estimates reached *P* value < 0.05/1,512. IVW and dIVW each identified eight of these pairs, and the weighted median estimator identified one.

At *P* value < 5 × 10^−8^, cognitive performance, depressive symptoms and subjective well-being retained a single SNP each (81 pairs, all 81 pairs usable in MRcML-Family-MA, IVW and dIVW), whereas the remaining four exposures retained zero SNPs (108 pairs). No method identified a Bonferroni-significant association in this group.

### 3.3 Overlap of significant exposure–outcome pairs across methods

Across the two IV selection thresholds, 42 distinct ordered pairs reached *P* value < 0.05/1,512 with at least one method (Figure 3A). Of these, 24 reached the cutoff only with MRcML-Family-MA, 15 with both MRcML-Family-MA and a conventional estimator, and three only with conventional estimators. IVW and dIVW identified the same 18 pairs. The weighted median estimator identified eight of these pairs. MR-Egger identified none. Of the 32 prioritized pairs, 19 were unique to MRcML-Family-MA and 13 were shared with conventional estimators.

**Figure 3:**
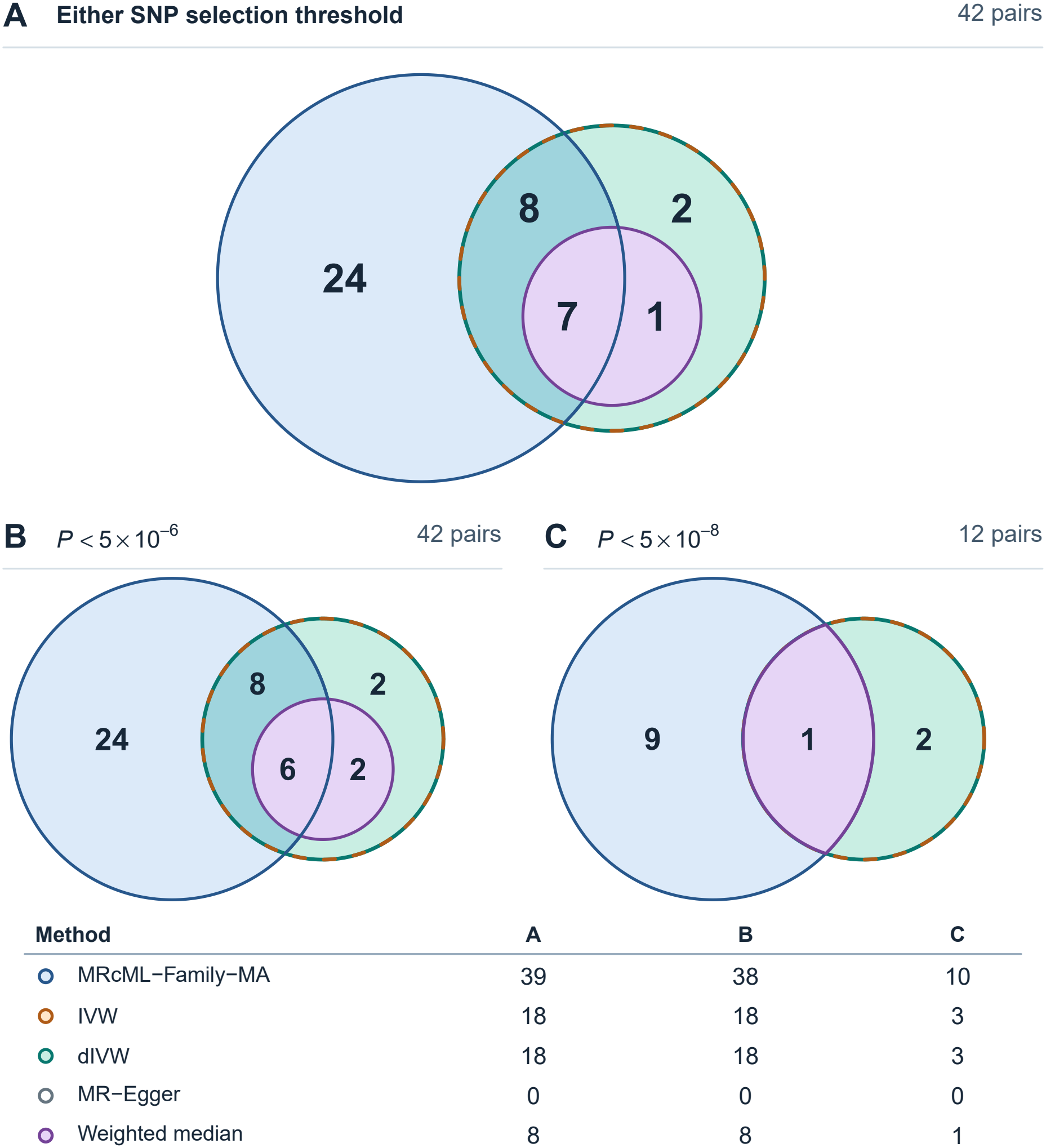
Overlap of ordered exposure–outcome pairs reaching *P* value < 0.05/1,512 across five MR methods. Panel A counts each pair once per method if it reached the cutoff at either IV selection threshold. Panels B and C show the results at *P* value < 5 × 10^−6^ and *P* value < 5 × 10^−8^, respectively. Numbers within regions count pairs identified by exactly the indicated combination of methods, irrespective of effect direction. The table gives the total number of pairs identified by each method. Alternating orange and green segments mark shared IVW and dIVW boundaries. The two sets coincide in all three panels. In C, the weighted median set coincides with the intersection of MRcML-Family-MA and IVW. MR-Egger identified no pairs. Counts refer to the full scan before prioritization by GoF and DP. Areas are schematic.

At *P* value < 5 × 10^−6^, MRcML-Family-MA and IVW or dIVW jointly identified 14 of the 42 pairs (Figure 3B). Their estimates agreed in sign for all 14. The weighted median estimator also identified six of these pairs, with the same sign. At *P* value < 5 × 10^−8^, only one of the 12 pairs was shared between MRcML-Family-MA and conventional estimators (Figure 3C). For this pair, non-HDL cholesterol on HDL cholesterol, the estimates differed in sign (Additional file 3, Table S759).

### 3.4 Pair-level estimates across the full scan

Figure 4 (panels A–U) and Additional file 2, Figure S4 (panels A–U) show Bonferroni-significant estimates and their adjusted CIs for the 42 pairs in Figure 3A. The final row of each subpanel shows the DP sensitivity estimate when the GoF test rejected the candidate.

**Figure 4:**
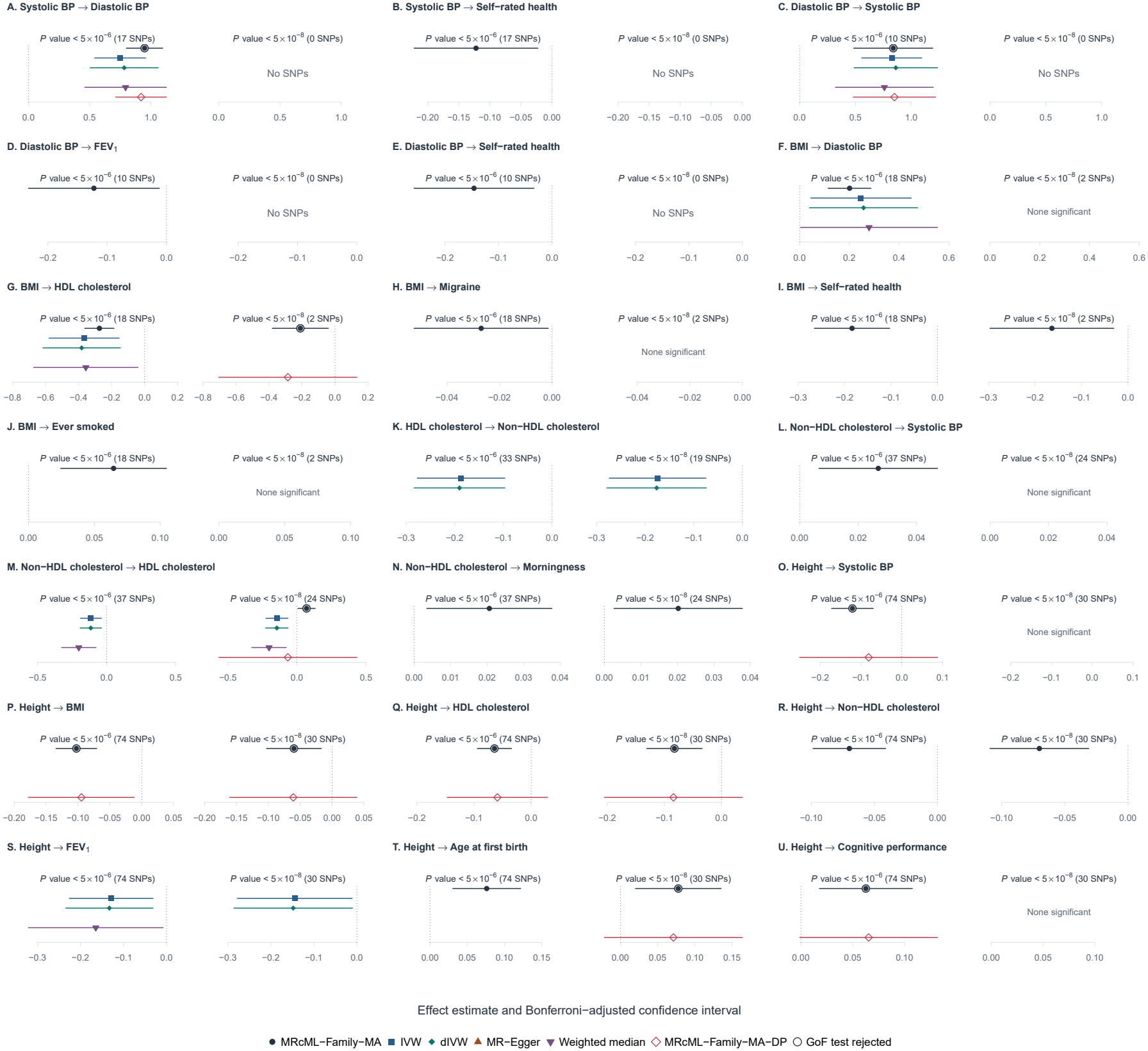
Forest plots for 21 of the 42 ordered pairs reaching *P* value < 0.05/1,512 with at least one method at either threshold. The exposures are systolic and diastolic BP (A–E), BMI (F–J), HDL and non-HDL cholesterol (K–N) and height (O–U). Each panel shows *P* value < 5 × 10^−6^ on the left and *P* value < 5×10^−8^ on the right, with retained SNP counts in parentheses. The six fixed rows show MRcML-Family-MA, IVW, dIVW, MR-Egger, the weighted median estimator and MRcML-Family-MA-DP, from top to bottom. Effect estimates are on the released phenotype scales (see Guan et al., 2025, for detailed phenotype definitions, coding, transformations and scales). Horizontal bars show Bonferroni-adjusted CIs (approximately 99.9967% per comparison). Dotted vertical lines mark zero. A double outline denotes GoF test rejection of the eligible candidate with the lowest modified BIC. The first five rows show estimates reaching *P* value < 0.05/1,512. Open diamonds show all DP sensitivity estimates after GoF rejection, each based on 200 valid refits. Empty subpanels distinguish zero retained SNPs from a lack of significant estimates.

#### 3.4.1 Blood pressure and BMI

At *P* value < 5 × 10^−6^, all four methods with significant estimates gave positive estimates in both directions between systolic and diastolic BP (Figure 4A and C). The GoF test rejected both MRcML-Family-MA candidates. For systolic BP on diastolic BP, the primary estimate was 0.948 (CI 0.800 to 1.097, *P* = 1.42 × 10^−154^) and the DP estimate was 0.920 (CI 0.712 to 1.127, *P* = 1.28 × 10^−75^). For diastolic BP on systolic BP, the corresponding estimates were 0.838 (CI 0.484 to 1.192, *P* = 8.63 × 10^−23^) and 0.849 (CI 0.481 to 1.216, *P* = 1.02 × 10^−21^). The estimates for both BP measures on self-rated health were negative (panels B and E), as was the estimate for diastolic BP on FEV_1_ (panel D).

At *P* value < 5×10^−6^, the estimates for BMI were positive for diastolic BP and ever smoking and negative for HDL cholesterol, migraine and self-rated health (Figure 4F–J). The estimate for BMI on self-rated health was *−*0.184 (CI *−*0.265 to *−*0.103, *P* = 4.23 × 10^−21^) at *P* value < 5 × 10^−6^ and *−*0.164 (CI *−*0.297 to *−*0.031, *P* = 3.29 × 10^−7^) at *P* value < 5 × 10^−8^. For BMI on HDL cholesterol, the estimates were *−*0.274 (CI *−*0.363 to *−*0.185, *P* = 1.10 × 10^−37^) and *−*0.210 (CI *−*0.380 to *−*0.040, *P* = 2.78 × 10^−7^), respectively. The GoF test rejected the candidate only at the stricter threshold, where the adjusted DP interval included zero.

#### 3.4.2 Lipid measures and height

Non-HDL cholesterol was positively associated with systolic BP at *P* value < 5 × 10^−6^ (Figure 4L). The estimates for non-HDL cholesterol on morningness were 0.021 (CI 0.003 to 0.038, *P* = 5.91×10^−7^) at *P* value < 5×10^−6^ and 0.020 (CI 0.003 to 0.038, *P* = 1.80×10^−6^) at *P* value < 5 × 10^−8^ (panel N). For non-HDL cholesterol on HDL cholesterol at *P* value < 5 × 10^−8^ (panel M), MRcML-Family-MA yielded 0.069 (CI 0.006 to 0.131, *P* = 5.11 × 10^−6^). The IVW, dIVW and weighted median estimates were *−*0.145 (CI *−*0.225 to *−*0.066, *P* = 3.73 × 10^−14^), *−*0.146 (CI *−*0.227 to *−*0.065, *P* = 6.65 × 10^−14^) and *−*0.203 (CI *−*0.328 to *−*0.077, *P* = 1.84 × 10^−11^), respectively. The DP estimate changed sign relative to the primary estimate and its adjusted interval included zero (*−*0.066, CI *−*0.566 to 0.433). For the reverse direction, both MRcML-Family-MA fits were unavailable (panel K).

Height was negatively associated with non-HDL cholesterol at both thresholds (Figure 4R). The estimates were *−*0.070 (CI *−*0.099 to *−*0.041, *P* = 5.44 × 10^−24^) at *P* value < 5 × 10^−6^ and *−*0.070 (CI *−*0.109 to *−*0.031, *P* = 8.79 × 10^−14^) at *P* value < 5 × 10^−8^. For height on BMI (panel P), the GoF test rejected both candidates. At *P* value < 5 × 10^−6^, the primary estimate was *−*0.102 (CI *−*0.134 to *−*0.070, *P* = 1.96 × 10^−40^) and the DP estimate was *−*0.095 (CI *−*0.178 to *−*0.012, *P* = 2.20 × 10^−6^). At *P* value < 5 × 10^−8^, the primary estimate was *−*0.060 (CI *−*0.103 to *−*0.017, *P* = 7.17 × 10^−9^) and the adjusted DP interval included zero. The DP intervals also included zero for height on systolic BP and HDL cholesterol (panels O and Q). IVW and dIVW identified a negative association of height with FEV_1_ at both thresholds, where the MRcML-Family-MA fits were unavailable (panel S).

Height was positively associated with age at first birth and hourly income at both thresholds. Only the estimates at *P* value < 5 × 10^−6^ met the prioritization criteria (Figure 4T and Additional file 2, Figure S4B). For height on cognitive performance, educational attainment and household income, all adjusted DP intervals included zero (Figure 4U and Additional file 2, Figure S4A and C).

#### 3.4.3 Respiratory and general health traits

At *P* value < 5 × 10^−6^, the MRcML-Family-MA estimates were negative in both directions between FEV_1_ and asthma (Additional file 2, Figure S4D and E). For FEV_1_ on asthma, the estimate was *−*0.080 (CI *−*0.148 to *−*0.012, *P* = 9.85 × 10^−7^). After GoF rejection, the DP estimate was *−*0.087 (CI *−*0.171 to *−*0.002, *P* = 1.97 × 10^−5^). For asthma on FEV_1_, the estimate was *−*0.468 (CI *−*0.779 to *−*0.158, *P* = 3.96 × 10^−10^) and the GoF test did not reject the candidate. Asthma was also negatively associated with household income (panel G). Hay fever was negatively associated with FEV_1_ and positively associated with asthma (panels H and I). IVW and dIVW identified the reverse association of asthma with hay fever, for which the MRcML-Family-MA fit was unavailable (panel F). Self-rated health was negatively associated with depressive symptoms and neuroticism (panels J and K).

#### 3.4.4 Reproductive, cognitive, socioeconomic and psychological traits

At *P* value < 5 × 10^−6^, later age at menarche was associated with lower BMI (Additional file 2, Figure S4L). Cognitive performance and hourly income were positively associated with educational attainment (panels M and O). Estimates for educational attainment on household income and the reverse direction were 0.429 (CI 0.075 to 0.783, *P* = 5.05 × 10^−7^) and 0.439 (CI 0.097 to 0.782, *P* = 9.78 × 10^−8^), respectively (panels N and P). Household income was also positively associated with hourly income (panel Q).

The estimates for depressive symptoms were negative for self-rated health and positive for neuroticism (Additional file 2, Figure S4R and S). For depressive symptoms on subjective well-being, the primary estimate was *−*0.604 (CI *−*1.097 to *−*0.112, *P* = 3.53 × 10^−7^) and the adjusted DP interval included zero (panel T). In the reverse direction, the estimate was *−*0.240 (CI *−*0.450 to *−*0.030, *P* = 2.12 × 10^−6^) and the GoF test did not reject the candidate (panel U).

## 4 Discussion

### 4.1 Prioritized associations and concordance with previous studies

Of 39 distinct pairs with Bonferroni-significant MRcML-Family-MA estimates, 32 met our post hoc criteria for interpretation (Additional file 3, Table S758). Nine pairs had significant primary estimates at both thresholds, but only three met the diagnostic criteria at both. Higher BMI was associated with poorer self-rated health, greater height with lower non-HDL cholesterol, and higher non-HDL cholesterol with greater morningness on the released scale. The two SNP sets were nested, so these comparisons assess sensitivity to IV selection within one dataset.

Among the prioritized pairs, seven agreed in direction with previous MR studies. At *P* value < 5 × 10^−6^, higher genetically predicted BMI was associated with higher diastolic BP, lower HDL cholesterol and a greater likelihood of ever smoking [3, 5, 9, 34]. Later age at menarche was associated with lower BMI, and asthma with lower household income [6, 35]. The inverse association of height with non-HDL cholesterol also agreed with earlier MR findings [4]. For BMI on HDL cholesterol at *P* value < 5 × 10^−8^, the GoF test rejected the candidate and the adjusted DP interval included zero.

For height on BMI, the GoF test rejected the candidate at both thresholds. At *P* value < 5 × 10^−6^, the negative DP estimate agreed in direction with previous MR studies [4, 7]. At *P* value < 5 × 10^−8^, the DP estimate was also negative, but its adjusted interval included zero. Thus, the evidence for this association depended on the IV selection threshold.

Two further pairs agreed in direction with descriptive studies. The positive estimate for height on age at first birth at *P* value < 5 × 10^−6^ was consistent with the trend across female height quintiles in a Finnish twin cohort, where the association was nonlinear in women and unclear in men [36]. At *P* value < 5×10^−8^, the adjusted DP interval included zero. The negative estimate for asthma on FEV_1_ level was consistent with faster longitudinal FEV_1_ decline in adults with asthma [37]. The cohort study assessed change over time, whereas our outcome was lung function at assessment.

For FEV_1_ on asthma, the upper bound of the adjusted DP interval was close to zero. The negative estimates in both directions could reflect shared determinants of lung function and asthma. Similarly, evidence linking education to subsequent income [15] only partly addresses the two directions between educational attainment and household income. The studies reviewed provided no direct comparison for non-HDL cholesterol on morningness, diastolic BP on FEV_1_ or household income on hourly income.

Both directions between systolic and diastolic BP remained significant after perturbation. The two traits share physiological determinants and have been used jointly to predict other outcomes [38]. Agreement across estimators and perturbations therefore leaves the direction of causation uncertain.

### 4.2 Sensitivity to perturbation after GoF rejection

For seven pairs, all adjusted DP intervals at thresholds with a significant primary estimate included zero. Five involved height as the exposure and systolic BP, HDL cholesterol, cognitive performance, educational attainment or household income as the outcome. Earlier studies reported lower systolic BP with greater genetically predicted height and attenuation of some socioeconomic associations in within-family analyses [7, 9, 13]. Our DP results leave substantial uncertainty about these effects.

The other two pairs were depressive symptoms on subjective well-being and non-HDL cholesterol on HDL cholesterol. For the lipid pair, the primary estimate was positive and the DP estimate negative. The three significant conventional estimates were also negative. Given the correlation among circulating lipids, isolating an effect of one lipid measure on another remains difficult [39].

### 4.3 Comparison with conventional offspring-only Mendelian randomization estimators

At *P* value < 5 × 10^−6^, IVW, dIVW and the weighted median estimator agreed in direction with MRcML-Family-MA for each pair shared with the respective method (Additional file 3, Table S759). At *P* value < 5 × 10^−8^, the single shared pair had opposite signs. These comparisons condition on both methods reaching the Bonferroni cutoff. The three-SNP requirement limited the number of pairs available to MR-Egger and the weighted median estimator [19, 40]. MRcML-Family-MA jointly uses offspring direct, paternal and maternal genetic associations with separate validity constraints, while IVW and dIVW use only the offspring direct genetic associations [24]. IVW and dIVW share a numerator, which helps explain their overlapping results. The dIVW correction for weak IVs does not address winner’s curse from reusing the exposure associations or sample overlap between the exposure and outcome FGWAS samples [21].

The 24 pairs that reached *P* value < 0.05/1,512 only with MRcML-Family-MA illustrate how the choice of estimator affected the scan. Differences in precision and fit availability also influenced which pairs crossed the cutoff. The counts alone cannot establish relative statistical power because the true effects are unknown. The opposing estimates for non-HDL cholesterol on HDL cholesterol illustrate why we assessed directional agreement separately from overlap in significance.

### 4.4 Limitations

We reused the offspring direct genetic associations with the exposure to select and rank SNPs and to estimate effects. This can induce winner’s curse, particularly near the selection thresholds [26, 27]. The exposure and outcome FGWAS samples came from the same UK Biobank release. We did not quantify sample overlap between the exposure and outcome FGWAS samples, and setting the cross-trait sampling covariance to zero may affect estimates and standard errors [28]. The model-averaged Wald CIs incorporate within-model variance and variation across eligible candidate estimates for a fixed set of screened SNPs. We chose the prioritization rule after reviewing the results. The resulting subset is exploratory and may depend on the power of the GoF test. The GoF test assesses model fit, and the DP analysis assesses sensitivity to perturbations. Neither establishes that the instruments satisfy all assumptions required for causal inference. Both the GoF statistic and the DP estimates depend on successful refitting. We continued sampling until we obtained 100 valid GoF refits and 200 valid DP refits per analysis. The calibration of the GoF test under this stopping rule remains uncertain. If convergence depends on the perturbed associations, excluding failed refits may affect both the estimated effect and its uncertainty. The LD estimates used for pruning are subject to sampling variation in the 503-person European reference panel. Variants close to the pruning threshold may therefore enter or leave the instrument set when the reference panel changes. Both selection thresholds use the same summary data and nested SNP sets. The scan also involved multiple testing across 756 ordered pairs and two selection thresholds. Independent family-based samples for IV selection and estimation, with cross-trait sampling covariance accounted for when the exposure and outcome samples overlap, would help assess these findings.

## 5 Conclusions

MRcML-Family-MA identified 39 ordered pairs, of which 32 met the post hoc criteria for interpretation. BMI on self-rated health, height on non-HDL cholesterol and non-HDL cholesterol on morningness qualified at both selection thresholds. Four of the 17 analyses with GoF rejection retained Bonferroni significance after DP, all at *P* value < 5 × 10^−6^. These included both directions between systolic and diastolic BP, height on BMI and FEV_1_ on asthma. Independent family-based samples with separate data for IV selection and estimation are needed to assess these findings.

## Declarations

### Ethics approval and consent to participate

The MR analyses used publicly released UK Biobank FGWAS summary statistics from Guan et al. [17]. LD pruning used the public 1000 Genomes Project Phase 3 European reference panel. The original studies obtained ethical approval and participant consent. This secondary analysis involved no new recruitment or collection of participant data.

### Consent for publication

Not applicable.

### Availability of data and materials

The SSGAC FGWAS summary statistics are available through the SSGAC data portal [17, 41]. The European LD reference files are available from OpenGWAS at http://fileserve.mrcieu.ac.uk/ld/1kg.v3.tgz. Pair-level results across all 756 ordered exposure–outcome pairs, both selection thresholds and all five MR methods (7,560 records indexed by exposure, outcome, selection threshold and method, together with GoF test status) are provided in Additional file 4. We used only records with status=ok to summarize estimates, CIs and *P* values. Some records with status=non_converged retain diagnostic values from fits that failed the convergence or agreement checks among candidate models. Additional file 5 provides DP estimates, adjusted CIs and refit counts for all 17 analyses after GoF rejection. Supplementary comparison matrices and forest plots are provided in Additional file 2 (Figures S1–S4), and all instrumental SNP tables (Additional file 3, Tables S1–S756) and summary supplementary tables (Additional file 3, Tables S757–S759) are provided in Additional file 3.

### Competing interests

The authors declare no competing interests.

### Funding

This work was supported by the National Natural Science Foundation of China (Grant No. 82574202) and the Hainan Province Science and Technology Special Fund (Grant No. ZDYF2025SHFZ046).

### Authors’ contributions

JHM curated the data, performed the statistical analyses, prepared the figures and tables, and drafted the manuscript. JDY and SQZ contributed to the statistical analyses and interpretation of the results. JHG and SZ assisted with data processing and verification of the analytical results. QWZ contributed to the literature review and interpretation of the findings. JYZ conceived and supervised the study and critically revised the manuscript for important intellectual content. All authors read and approved the final manuscript.

## Supporting information

Additional file 5 - MRcML-Family-MA-DP sensitivity results

Additional file 4 - Pair-level MR results

## Data Availability

The UK Biobank family-based genome-wide association study summary statistics are available after account registration and login through the Social Science Genetic Association Consortium (SSGAC) data portal (https://thessgac.com/). We used the extended UK Biobank results from Guan et al. (2025), entries 1-28 (guan_2025_ext_). The 1000 Genomes Project Phase 3 European linkage disequilibrium reference panel is available from OpenGWAS (http://fileserve.mrcieu.ac.uk/ld/1kg.v3.tgz). Additional file 3 lists the instrumental SNPs for each ordered pair. Additional file 4 contains all 7,560 pair-level records across 756 ordered pairs, two selection thresholds and five methods. Additional file 5 provides data-perturbation estimates, adjusted confidence intervals and refit counts for all 17 analyses after goodness-of-fit rejection.

http://fileserve.mrcieu.ac.uk/ld/1kg.v3.tgz

## Acknowledgements

This study used publicly available summary statistics accessed via the SSGAC website [41] on December 3, 2026. The authors thank the SSGAC investigators, UK Biobank participants, and all contributing studies for making these data available to the research community. We thank the 1000 Genomes Project participants and investigators and the OpenGWAS team for making the LD reference panel available.

## Additional files

- **Additional file 1:** Supplementary Text (PDF). Supplementary Note 1: Data source and instrumental variable screening; Supplementary Note 2: Allele harmonization and family-based Mendelian randomization estimation; Supplementary Note 3: Conventional offspring-only Mendelian randomization estimators; and Supplementary Note 4: Goodness-of-fit test and data perturbation.
- **Additional file 2:** Supplementary Figures S1–S4 (PDF). Comparison matrices of effect direction, Bonferroni significance and GoF test rejection indicators across five MR methods for respiratory/general health (Figure S1), substance-use/reproductive (Figure S2) and cognitive/socioeconomic/psychological (Figure S3) exposure groups, and forest plots for the remaining 21 pairs that were significant after Bonferroni correction in at least one method at either selection threshold (Figure S4).
- **Additional file 3:** Supplementary Tables S1–S759 (PDF). Instrumental SNPs, single-SNP *F* statistics and inclusion at the stricter selection threshold across all 756 ordered exposure–outcome pairs (Tables S1–S756), and summary tables of MRcML-Family-MA fit availability (Table S757), prior evidence for 32 prioritized pairs and the remaining 7 Bonferroni-significant MRcML-Family-MA pairs (Table S758) and directional agreement of each conventional offspring-only MR estimator with MRcML-Family-MA, among pairs significant with both methods at the same threshold (Table S759).
- **Additional file 4:** Pair-level MR results (TSV). Pair-level estimates, Bonferroni-adjusted CIs, *P* values, fit status and GoF test status across all 756 ordered pairs, two selection thresholds and five MR methods (7,560 records).
- **Additional file 5:** MRcML-Family-MA-DP sensitivity results (TSV). Effect estimates, standard errors, adjusted CIs, *P* values and refit counts for all 17 analyses with Bonferroni-significant primary estimates and GoF rejection.

## Notes

### Competing Interest Statement

The authors have declared no competing interest.

### Author Declarations

This secondary analysis used UK Biobank family-based genome-wide association study summary statistics obtained after registration with the Social Science Genetic Association Consortium (https://thessgac.com/) and the publicly available 1000 Genomes Project Phase 3 European reference panel for linkage disequilibrium pruning. The original studies obtained ethics approval and participant consent. We did not recruit participants or collect new participant data. No separate ethics committee or institutional review board approval or waiver was obtained for this secondary analysis.

