## Additional file 2 - Supplementary Figures S1-S4 for "Family-Based Mendelian Randomization Study Across 28 UK Biobank Phenotypes"

### Family-Based Mendelian Randomization Study Across 28 UK Biobank Phenotypes


Jia-Hao Mai, Jun-Da Yu, Si-Qi Zeng, Jin-Hao Guo, Shun Zhang, Qiu-Wen Zhu and Ji-Yuan Zhou


This companion file (Additional file 2) contains Supplementary Figures S1–S4. Figures S1–S3 show estimate direction by exposure group, together with Bonferroni significance and goodness-of-fit (GoF) test rejection indicators for the eligible candidate with the lowest modified Bayesian information criterion (BIC; hereafter modified BIC). We compare Mendelian randomization based on constrained maximum likelihood for families with model averaging (MRcML-Family-MA) with four conventional offspring-only Mendelian randomization (MR) estimators: the inverse-variance weighted (IVW) method, the debiased inverse-variance weighted (dIVW) method, MR-Egger and the weighted median estimator. Figure S4 shows 21 pairs that were significant after Bonferroni correction in at least one method at either selection threshold. The figures show the full scan. Additional file 3, Table S758 identifies the 32 pairs prioritized after the diagnostic assessment. Figure S4 includes data-perturbation (DP) sensitivity estimates for five pairs.

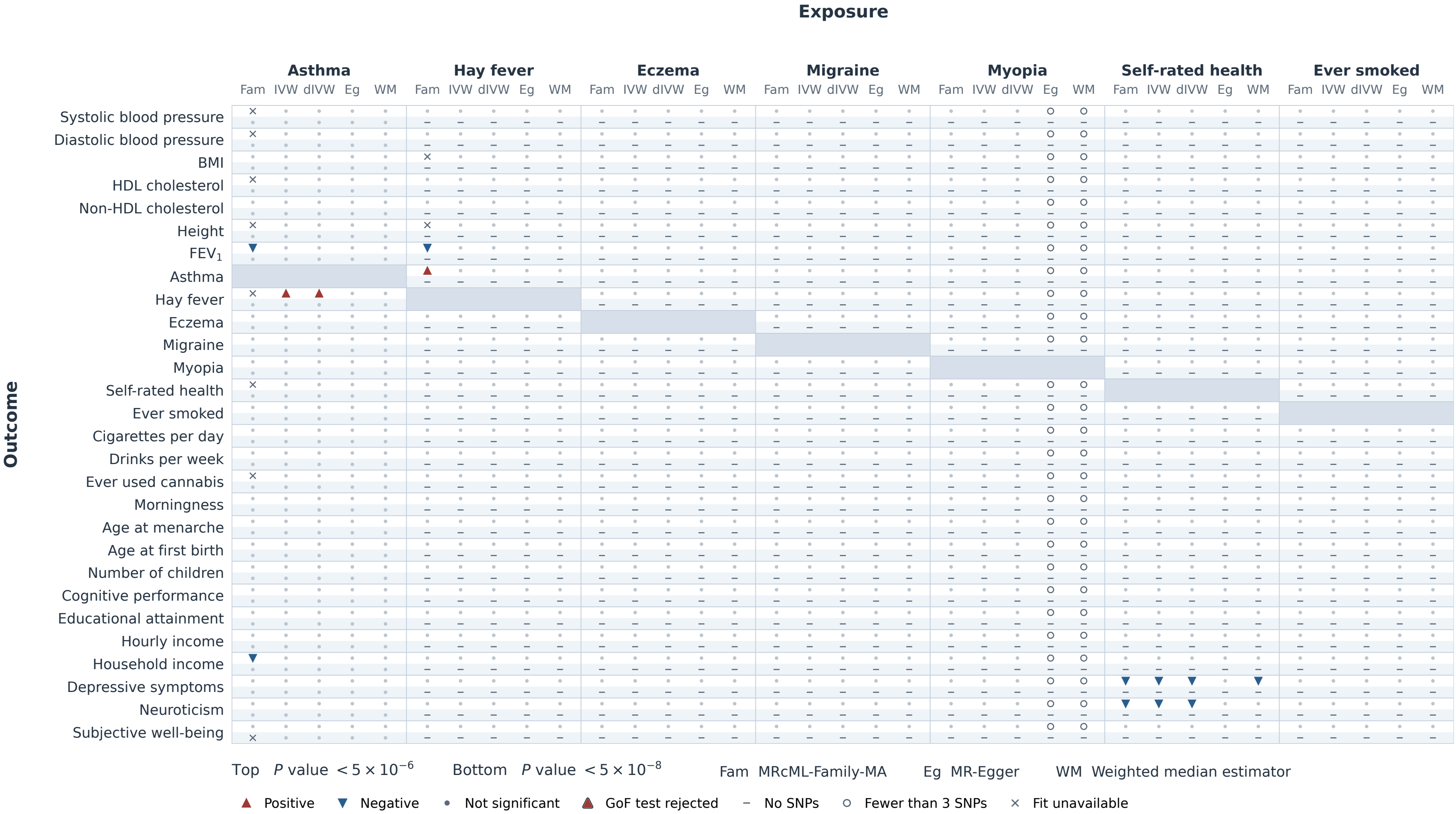


**Figure S1:** Comparison of estimates for asthma, hay fever, eczema, migraine, myopia, self-rated health and ever smoked as exposures. Columns represent exposures and rows represent outcomes. Each cell shows, from left to right, MRcML-Family-MA (Fam), IVW, dIVW, MR-Egger (Eg) and the weighted median estimator (WM). The upper row uses $P$ value $< 5 \times 10^{-6}$ and the shaded lower row uses $P$ value $< 5 \times 10^{-8}$. Red upward and blue downward triangles indicate positive and negative estimates reaching $P$ value $< 0.05/1{,}512$. Gray dots indicate usable estimates that did not reach the cutoff. A double outline denotes GoF rejection. Dashes denote zero retained SNPs, open circles denote insufficient SNPs for MR-Egger or the weighted median estimator, crosses denote unavailable fits, and self-pairs are blank.

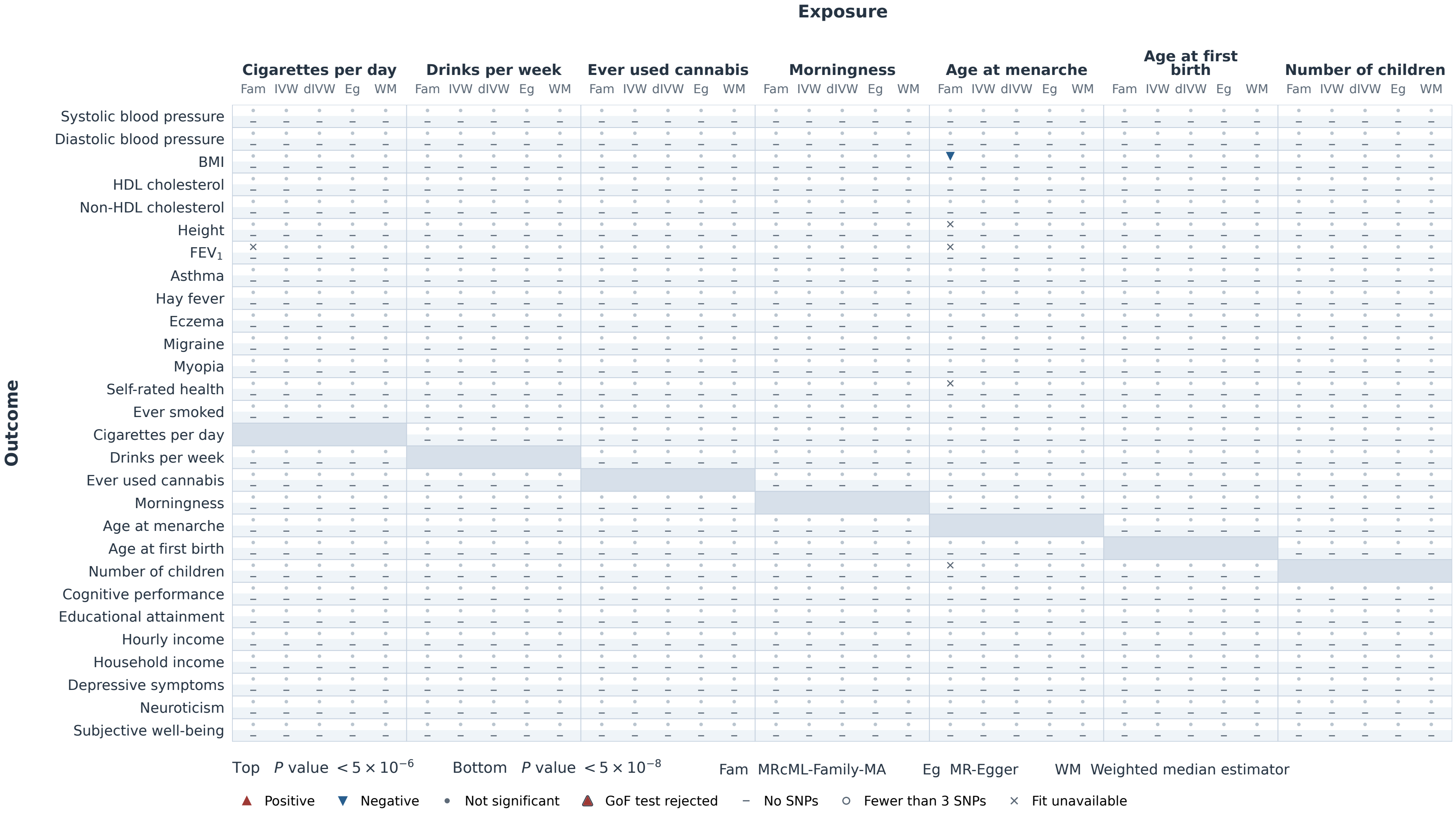


**Figure S2:** Comparison of estimates for cigarettes per day, drinks per week, ever used cannabis, morningness, age at menarche, age at first birth and number of children as exposures. Columns represent exposures and rows represent outcomes. Each cell shows, from left to right, MRcML-Family-MA (Fam), IVW, dIVW, MR-Egger (Eg) and the weighted median estimator (WM). The upper row uses $P$ value $< 5 \times 10^{-6}$ and the shaded lower row uses $P$ value $< 5 \times 10^{-8}$. Red upward and blue downward triangles indicate positive and negative estimates reaching $P$ value $< 0.05/1{,}512$. Gray dots indicate usable estimates that did not reach the cutoff. A double outline denotes GoF rejection. Dashes denote zero retained SNPs, open circles denote insufficient SNPs for MR-Egger or the weighted median estimator, crosses denote unavailable fits, and self-pairs are blank.

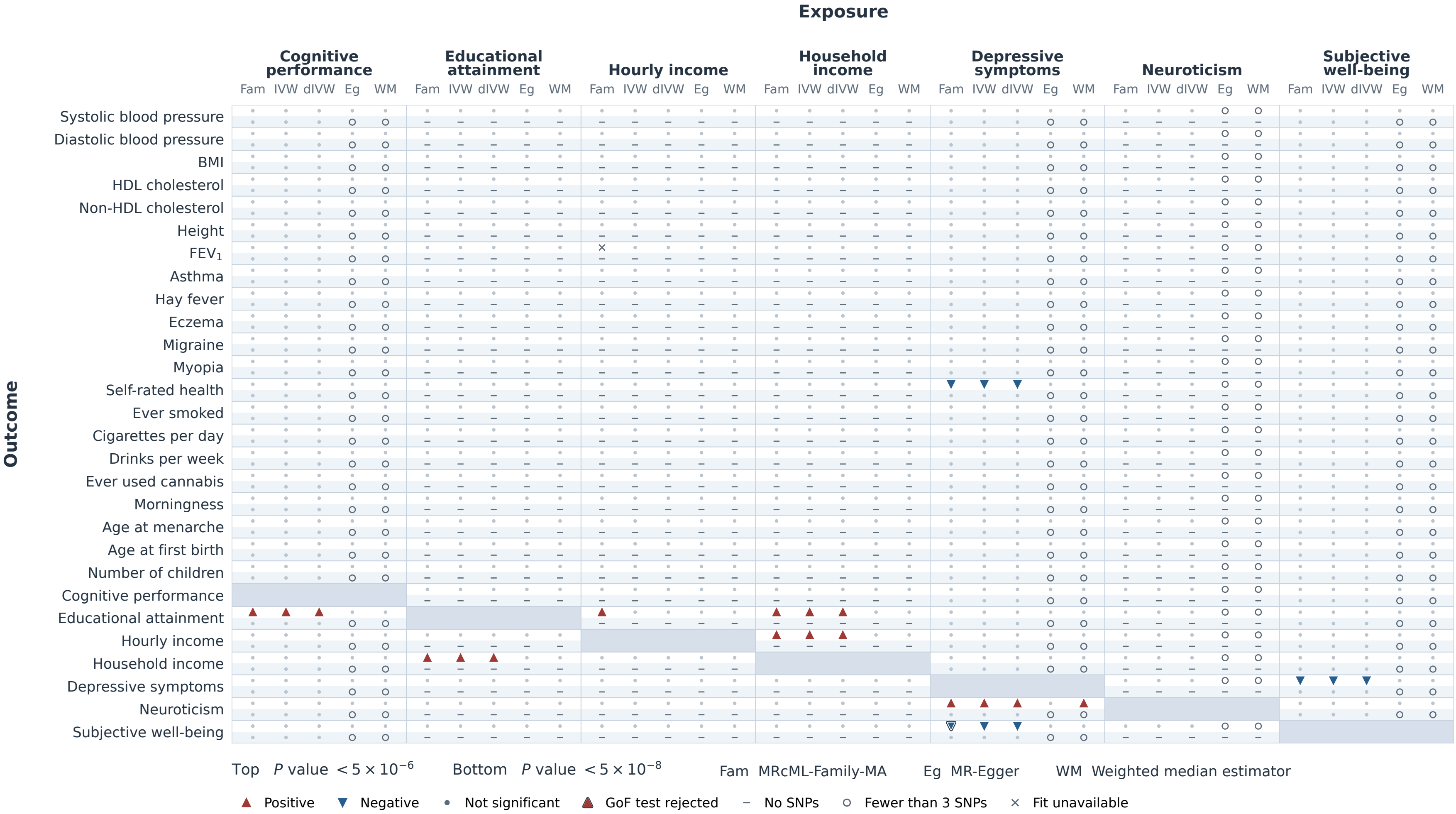



**Figure S3:** Comparison of estimates for cognitive performance, educational attainment, hourly income, household income, depressive symptoms, neuroticism and subjective well-being as exposures. Columns represent exposures and rows represent outcomes. Each cell shows, from left to right, MRcML-Family-MA (Fam), IVW, dIVW, MR-Egger (Eg) and the weighted median estimator (WM). The upper row uses $P$ value $< 5 \times 10^{-6}$ and the shaded lower row uses $P$ value $< 5 \times 10^{-8}$. Red upward and blue downward triangles indicate positive and negative estimates reaching $P$ value $< 0.05/1{,}512$. Gray dots indicate usable estimates that did not reach the cutoff. A double outline denotes GoF rejection. Dashes denote zero retained SNPs, open circles denote insufficient SNPs for MR-Egger or the weighted median estimator, crosses denote unavailable fits, and self-pairs are blank.

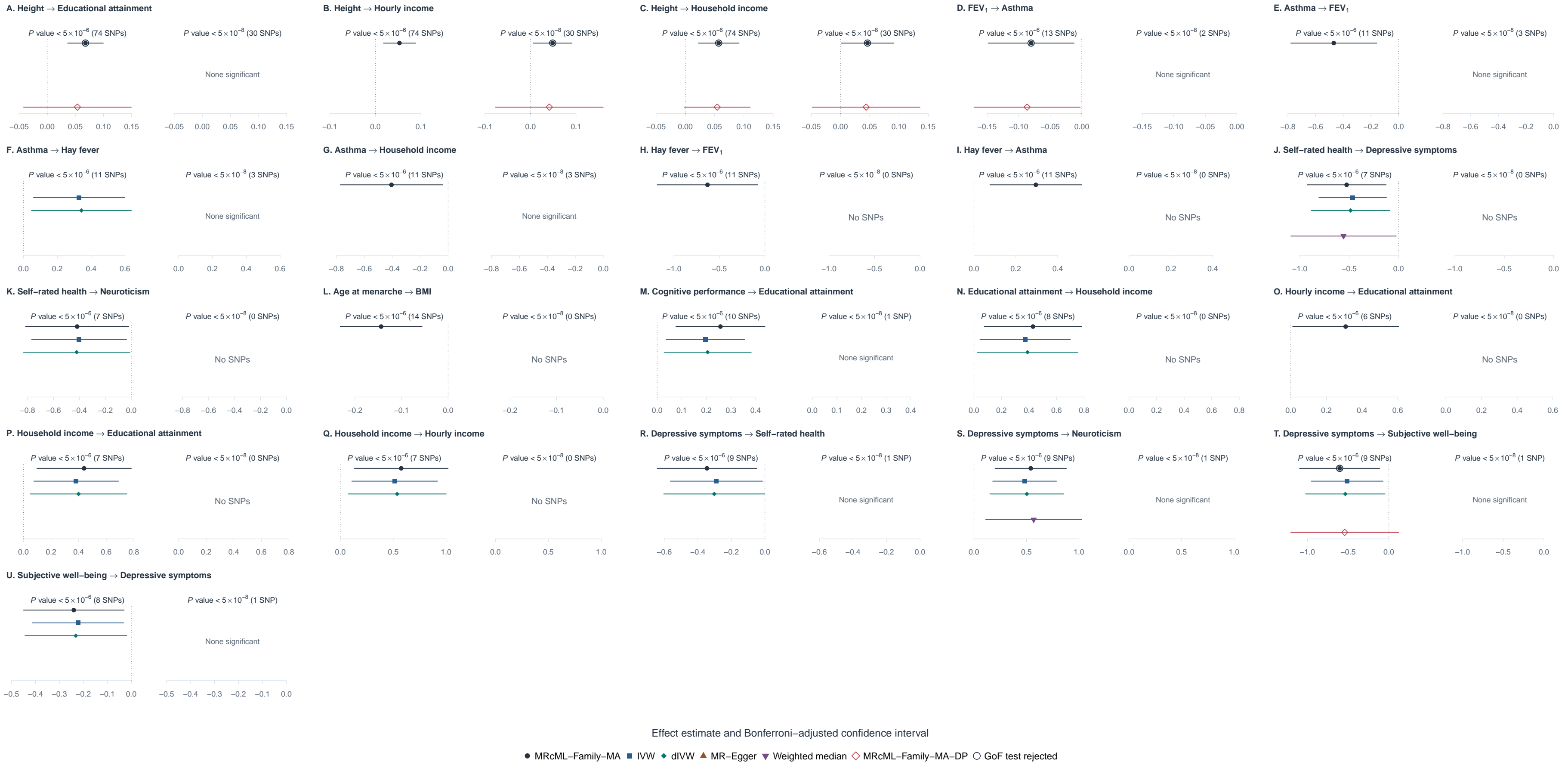



**Figure S4:** Forest plots for the remaining 21 ordered pairs reaching $P$ value $< 0.05/1{,}512$ with at least one method at either threshold. Panels A–C show height as the exposure, D–K respiratory and general health exposures, L age at menarche, and M–U cognitive, socioeconomic and psychological exposures. Each panel shows $P$ value $< 5 \times 10^{-6}$ on the left and $P$ value $< 5 \times 10^{-8}$ on the right, with retained SNP counts in parentheses. The six fixed rows show MRcML-Family-MA, IVW, dIVW, MR-Egger, the weighted median estimator and MRcML-Family-MA-DP, from top to bottom. Effect estimates are on the released phenotype scales (see Guan et al., 2025, for detailed phenotype definitions, coding, transformations and scales). Horizontal bars show Bonferroni-adjusted CIs (approximately 99.9967% per comparison). Dotted vertical lines mark zero. A double outline denotes GoF test rejection of the eligible candidate with the lowest modified BIC. The first five rows show estimates reaching $P$ value $< 0.05/1{,}512$. Open diamonds show all DP sensitivity estimates after GoF rejection, each based on 200 valid refits. Empty subpanels distinguish zero retained SNPs from a lack of significant estimates.
