## Additional file 3 - Supplementary Tables S1-S759 for "Family-Based Mendelian Randomization Study Across 28 UK Biobank Phenotypes"

Family-Based Mendelian Randomization Study Across 28 UK Biobank Phenotypes


Jia-Hao Mai, Jun-Da Yu, Si-Qi Zeng, Jin-Hao Guo, Shun Zhang, Qiu-Wen Zhu and Ji-Yuan Zhou


This companion file (Additional file 3) contains all supplementary tables for the manuscript: instrumental single nucleotide polymorphism (SNP) tables for all 756 ordered exposure–outcome pairs (Supplementary Tables S1–S756) and summary tables (Supplementary Tables S757–S759).

#### Instrumental SNPs (Supplementary Tables S1–S756)

Each of the 756 ordered exposure–outcome pairs has a separate table. Each row lists a SNP retained at $P$ value $< 5 \times 10^{-6}$ after LD pruning with the 1000 Genomes Project Phase 3 European reference panel, harmonization and quality control. The Strict column identifies SNPs retained at the stricter selection threshold ($P$ value $< 5 \times 10^{-8}$). These are the input SNPs for Mendelian randomization based on constrained maximum likelihood for families with model averaging (MRcML-Family-MA) and the conventional offspring-only Mendelian randomization (MR) estimators. BMI denotes body mass index, and HDL denotes high-density lipoprotein. $\text{FEV}_1$ denotes forced expiratory volume in 1 second.

Chr denotes chromosome and EA/OA denotes the effect and non-effect alleles. Both the exposure and outcome associations are oriented to the listed effect allele. The estimates $\hat{\gamma}$ and $\hat{\beta}$ are the SNP associations with the exposure and outcome, respectively, on the released family-based genome-wide association study phenotype scales (see Guan et al. [1] for detailed phenotype definitions, coding, transformations and scales). The subscripts $o$, $f$, and $m$ denote offspring, father, and mother, respectively. SE denotes standard error. The single-SNP $F$ statistic is $F = [\hat{\gamma}_o/\text{SE}(\hat{\gamma}_o)]^2$, calculated before rounding the displayed estimates. SNPs are ordered by chromosome and position. The PDF bookmarks list outcomes under each exposure.

#### Exposure index



- **Age at first birth** **3**
- **Age at menarche** **12**
- **Asthma** **26**
- **BMI** **40**
- **Cigarettes per day** **67**
- **Cognitive performance** **76**
- **Depressive symptoms** **90**
- **Diastolic blood pressure** **99**
- **Drinks per week** **113**
- **Eczema** **119**
- **Educational attainment** **133**
- **Ever smoked** **142**
- **Ever used cannabis** **149**
- **$\text{FEV}_1$** **156**
- **Hay fever** **170**

**HDL cholesterol** **184**

**Height** **211**

**Hourly income** **292**

**Household income** **301**

**Migraine** **310**

**Morningness** **324**

**Myopia** **333**

**Neuroticism** **339**

**Non-HDL cholesterol** **345**

**Number of children** **399**

**Self-rated health** **406**

**Subjective well-being** **415**

**Systolic blood pressure** **424**

### Age at first birth

**Table S1:** Age at first birth → Age at menarche (7 SNPs, 0 at the stricter selection threshold)

| | | | | Exposure | | | | | | Outcome | | | | | | | |
|---|---|---|---|---|---|---|---|---|---|---|---|---|---|---|---|---|---|
| SNP | Chr | Position (bp) | EA/OA | $\hat{\gamma}_o$ | SE | $\hat{\gamma}_f$ | SE | $\hat{\gamma}_m$ | SE | $\hat{\beta}_o$ | SE | $\hat{\beta}_f$ | SE | $\hat{\beta}_m$ | SE | $F$ | Strict |
| rs75565180 | 5 | 77543358 | A/G | -0.245621 | 0.049292 | 0.236776 | 0.100586 | 0.211321 | 0.092928 | 0.018211 | 0.042246 | -0.077702 | 0.080561 | -0.016597 | 0.075269 | 24.830 | No |
| rs849078 | 7 | 156356481 | T/C | -0.075009 | 0.016374 | 0.103559 | 0.033875 | 0.040119 | 0.030722 | -0.027131 | 0.014057 | 0.029672 | 0.027742 | 0.020498 | 0.025003 | 20.985 | No |
| rs72704270 | 9 | 8107057 | T/C | 0.124850 | 0.025372 | -0.171025 | 0.051325 | -0.080334 | 0.047402 | 0.040545 | 0.021516 | -0.035385 | 0.042961 | -0.047103 | 0.039483 | 24.214 | No |
| rs716738 | 9 | 134696326 | C/T | 0.071939 | 0.015755 | -0.070813 | 0.032633 | -0.072139 | 0.030398 | -0.008501 | 0.013517 | 0.009138 | 0.027132 | 0.006280 | 0.025196 | 20.849 | No |
| rs61843844 | 10 | 32111198 | G/T | 0.195934 | 0.038657 | -0.156347 | 0.082499 | -0.195620 | 0.075767 | -0.002156 | 0.033264 | 0.052027 | 0.068459 | -0.024772 | 0.062850 | 25.690 | No |
| rs675796 | 12 | 118176857 | T/A | 0.077156 | 0.016269 | -0.048603 | 0.033685 | -0.095631 | 0.030479 | -0.005197 | 0.013979 | 0.006519 | 0.027632 | 0.011458 | 0.024884 | 22.491 | No |
| rs116866809 | 15 | 83697344 | T/C | -0.323521 | 0.069611 | 0.235772 | 0.151965 | 0.320934 | 0.142158 | 0.005312 | 0.059976 | 0.253635 | 0.125275 | -0.211485 | 0.115412 | 21.600 | No |

**Table S2:** Age at first birth → Asthma (7 SNPs, 0 at the stricter selection threshold)

| | | | | Exposure | | | | | | Outcome | | | | | | | |
|---|---|---|---|---|---|---|---|---|---|---|---|---|---|---|---|---|---|
| SNP | Chr | Position (bp) | EA/OA | $\hat{\gamma}_o$ | SE | $\hat{\gamma}_f$ | SE | $\hat{\gamma}_m$ | SE | $\hat{\beta}_o$ | SE | $\hat{\beta}_f$ | SE | $\hat{\beta}_m$ | SE | $F$ | Strict |
| rs75565180 | 5 | 77543358 | A/G | -0.245621 | 0.049292 | 0.236776 | 0.100586 | 0.211321 | 0.092928 | 0.017543 | 0.011918 | -0.018401 | 0.023607 | -0.018202 | 0.022140 | 24.830 | No |
| rs849078 | 7 | 156356481 | T/C | -0.075009 | 0.016374 | 0.103559 | 0.033875 | 0.040119 | 0.030722 | -0.003954 | 0.003963 | 0.019146 | 0.007850 | -0.008985 | 0.007112 | 20.985 | No |
| rs72704270 | 9 | 8107057 | T/C | 0.124850 | 0.025372 | -0.171025 | 0.051325 | -0.080334 | 0.047402 | 0.004421 | 0.006067 | -0.004626 | 0.012032 | 0.001235 | 0.011099 | 24.214 | No |
| rs716738 | 9 | 134696326 | C/T | 0.071939 | 0.015755 | -0.070813 | 0.032633 | -0.072139 | 0.030398 | -0.001615 | 0.003801 | 0.010623 | 0.007715 | -0.008983 | 0.007191 | 20.849 | No |
| rs61843844 | 10 | 32111198 | G/T | 0.195934 | 0.038657 | -0.156347 | 0.082499 | -0.195620 | 0.075767 | -0.011164 | 0.009360 | -0.025467 | 0.019012 | 0.047565 | 0.017493 | 25.690 | No |
| rs675796 | 12 | 118176857 | T/A | 0.077156 | 0.016269 | -0.048603 | 0.033685 | -0.095631 | 0.030479 | -0.002138 | 0.003948 | 0.007781 | 0.007795 | -0.003849 | 0.007084 | 22.491 | No |
| rs116866809 | 15 | 83697344 | T/C | -0.323521 | 0.069611 | 0.235772 | 0.151965 | 0.320934 | 0.142158 | 0.000027 | 0.016546 | -0.002652 | 0.033937 | -0.001710 | 0.032071 | 21.600 | No |

**Table S3:** Age at first birth → BMI (7 SNPs, 0 at the stricter selection threshold)

| | | | | Exposure | | | | | | Outcome | | | | | | | |
|---|---|---|---|---|---|---|---|---|---|---|---|---|---|---|---|---|---|
| SNP | Chr | Position (bp) | EA/OA | $\hat{\gamma}_o$ | SE | $\hat{\gamma}_f$ | SE | $\hat{\gamma}_m$ | SE | $\hat{\beta}_o$ | SE | $\hat{\beta}_f$ | SE | $\hat{\beta}_m$ | SE | $F$ | Strict |
| rs75565180 | 5 | 77543358 | A/G | -0.245621 | 0.049292 | 0.236776 | 0.100586 | 0.211321 | 0.092928 | 0.035083 | 0.031021 | -0.042834 | 0.061567 | 0.000216 | 0.057806 | 24.830 | No |
| rs849078 | 7 | 156356481 | T/C | -0.075009 | 0.016374 | 0.103559 | 0.033875 | 0.040119 | 0.030722 | 0.003359 | 0.010197 | 0.021549 | 0.020430 | -0.026723 | 0.018584 | 20.985 | No |
| rs72704270 | 9 | 8107057 | T/C | 0.124850 | 0.025372 | -0.171025 | 0.051325 | -0.080334 | 0.047402 | 0.019477 | 0.015744 | -0.029303 | 0.031455 | 0.012183 | 0.029022 | 24.214 | No |
| rs716738 | 9 | 134696326 | C/T | 0.071939 | 0.015755 | -0.070813 | 0.032633 | -0.072139 | 0.030398 | -0.001198 | 0.009886 | 0.016256 | 0.020176 | -0.015029 | 0.018818 | 20.849 | No |
| rs61843844 | 10 | 32111198 | G/T | 0.195934 | 0.038657 | -0.156347 | 0.082499 | -0.195620 | 0.075767 | 0.005609 | 0.024326 | -0.073916 | 0.049850 | 0.073281 | 0.045888 | 25.690 | No |
| rs675796 | 12 | 118176857 | T/A | 0.077156 | 0.016269 | -0.048603 | 0.033685 | -0.095631 | 0.030479 | 0.007780 | 0.010158 | -0.006061 | 0.020299 | -0.006881 | 0.018502 | 22.491 | No |
| rs116866809 | 15 | 83697344 | T/C | -0.323521 | 0.069611 | 0.235772 | 0.151965 | 0.320934 | 0.142158 | -0.005685 | 0.042923 | 0.035544 | 0.088565 | -0.006916 | 0.083357 | 21.600 | No |

**Table S4:** Age at first birth → Cigarettes per day (7 SNPs, 0 at the stricter selection threshold)

| | | | | Exposure | | | | | | Outcome | | | | | | | |
|---|---|---|---|---|---|---|---|---|---|---|---|---|---|---|---|---|---|
| SNP | Chr | Position (bp) | EA/OA | $\hat{\gamma}_o$ | SE | $\hat{\gamma}_f$ | SE | $\hat{\gamma}_m$ | SE | $\hat{\beta}_o$ | SE | $\hat{\beta}_f$ | SE | $\hat{\beta}_m$ | SE | $F$ | Strict |
| rs75565180 | 5 | 77543358 | A/G | -0.245621 | 0.049292 | 0.236776 | 0.100586 | 0.211321 | 0.092928 | -0.019140 | 0.057547 | -0.158876 | 0.121384 | 0.260683 | 0.118103 | 24.830 | No |
| rs849078 | 7 | 156356481 | T/C | -0.075009 | 0.016374 | 0.103559 | 0.033875 | 0.040119 | 0.030722 | -0.002268 | 0.019174 | 0.006704 | 0.039838 | -0.000291 | 0.036331 | 20.985 | No |
| rs72704270 | 9 | 8107057 | T/C | 0.124850 | 0.025372 | -0.171025 | 0.051325 | -0.080334 | 0.047402 | 0.035955 | 0.028819 | -0.066180 | 0.060847 | 0.001027 | 0.056062 | 24.214 | No |
| rs716738 | 9 | 134696326 | C/T | 0.071939 | 0.015755 | -0.070813 | 0.032633 | -0.072139 | 0.030398 | -0.032258 | 0.018371 | 0.040503 | 0.040665 | 0.018479 | 0.038242 | 20.849 | No |
| rs61843844 | 10 | 32111198 | G/T | 0.195934 | 0.038657 | -0.156347 | 0.082499 | -0.195620 | 0.075767 | 0.038135 | 0.042978 | -0.027490 | 0.093302 | -0.024456 | 0.086936 | 25.690 | No |
| rs675796 | 12 | 118176857 | T/A | 0.077156 | 0.016269 | -0.048603 | 0.033685 | -0.095631 | 0.030479 | -0.000028 | 0.019322 | 0.009513 | 0.040665 | -0.025653 | 0.037228 | 22.491 | No |
| rs116866809 | 15 | 83697344 | T/C | -0.323521 | 0.069611 | 0.235772 | 0.151965 | 0.320934 | 0.142158 | 0.229011 | 0.083985 | -0.272986 | 0.175316 | -0.255709 | 0.173120 | 21.600 | No |

**Table S5:** Age at first birth → Cognitive performance (7 SNPs, 0 at the stricter selection threshold)

| | | | | Exposure | | | | | | Outcome | | | | | | | |
|---|---|---|---|---|---|---|---|---|---|---|---|---|---|---|---|---|---|
| SNP | Chr | Position (bp) | EA/OA | $\hat{\gamma}_o$ | SE | $\hat{\gamma}_f$ | SE | $\hat{\gamma}_m$ | SE | $\hat{\beta}_o$ | SE | $\hat{\beta}_f$ | SE | $\hat{\beta}_m$ | SE | $F$ | Strict |
| rs75565180 | 5 | 77543358 | A/G | -0.245621 | 0.049292 | 0.236776 | 0.100586 | 0.211321 | 0.092928 | 0.054538 | 0.050926 | -0.112470 | 0.100489 | -0.017941 | 0.094898 | 24.830 | No |
| rs849078 | 7 | 156356481 | T/C | -0.075009 | 0.016374 | 0.103559 | 0.033875 | 0.040119 | 0.030722 | 0.004500 | 0.016511 | 0.000225 | 0.032652 | -0.007678 | 0.030028 | 20.985 | No |
| rs72704270 | 9 | 8107057 | T/C | 0.124850 | 0.025372 | -0.171025 | 0.051325 | -0.080334 | 0.047402 | 0.000236 | 0.025479 | -0.029102 | 0.050827 | 0.025804 | 0.046545 | 24.214 | No |
| rs716738 | 9 | 134696326 | C/T | 0.071939 | 0.015755 | -0.070813 | 0.032633 | -0.072139 | 0.030398 | 0.012456 | 0.015827 | 0.034698 | 0.031535 | -0.060630 | 0.029445 | 20.849 | No |
| rs61843844 | 10 | 32111198 | G/T | 0.195934 | 0.038657 | -0.156347 | 0.082499 | -0.195620 | 0.075767 | -0.011086 | 0.039383 | 0.048705 | 0.080213 | 0.000885 | 0.073804 | 25.690 | No |
| rs675796 | 12 | 118176857 | T/A | 0.077156 | 0.016269 | -0.048603 | 0.033685 | -0.095631 | 0.030479 | 0.000069 | 0.016294 | 0.002600 | 0.032094 | -0.007845 | 0.029507 | 22.491 | No |
| rs116866809 | 15 | 83697344 | T/C | -0.323521 | 0.069611 | 0.235772 | 0.151965 | 0.320934 | 0.142158 | 0.058114 | 0.068406 | -0.067800 | 0.140481 | -0.067186 | 0.129653 | 21.600 | No |

**Table S6:** Age at first birth → Depressive symptoms (7 SNPs, 0 at the stricter selection threshold)

| | | | | Exposure | | | | | | Outcome | | | | | | | |
|---|---|---|---|---|---|---|---|---|---|---|---|---|---|---|---|---|---|
| SNP | Chr | Position (bp) | EA/OA | $\hat{\gamma}_o$ | SE | $\hat{\gamma}_f$ | SE | $\hat{\gamma}_m$ | SE | $\hat{\beta}_o$ | SE | $\hat{\beta}_f$ | SE | $\hat{\beta}_m$ | SE | $F$ | Strict |
| rs75565180 | 5 | 77543358 | A/G | -0.245621 | 0.049292 | 0.236776 | 0.100586 | 0.211321 | 0.092928 | 0.026890 | 0.033216 | -0.074799 | 0.065671 | 0.061116 | 0.061524 | 24.830 | No |
| rs849078 | 7 | 156356481 | T/C | -0.075009 | 0.016374 | 0.103559 | 0.033875 | 0.040119 | 0.030722 | -0.000395 | 0.011039 | 0.019796 | 0.021880 | -0.014794 | 0.019818 | 20.985 | No |
| rs72704270 | 9 | 8107057 | T/C | 0.124850 | 0.025372 | -0.171025 | 0.051325 | -0.080334 | 0.047402 | -0.002071 | 0.016834 | 0.002444 | 0.033447 | 0.025555 | 0.030825 | 24.214 | No |
| rs716738 | 9 | 134696326 | C/T | 0.071939 | 0.015755 | -0.070813 | 0.032633 | -0.072139 | 0.030398 | 0.004251 | 0.010564 | -0.001552 | 0.021423 | -0.002640 | 0.019971 | 20.849 | No |
| rs61843844 | 10 | 32111198 | G/T | 0.195934 | 0.038657 | -0.156347 | 0.082499 | -0.195620 | 0.075767 | 0.023144 | 0.026069 | -0.035814 | 0.053273 | -0.013746 | 0.048957 | 25.690 | No |
| rs675796 | 12 | 118176857 | T/A | 0.077156 | 0.016269 | -0.048603 | 0.033685 | -0.095631 | 0.030479 | 0.022754 | 0.010979 | -0.005292 | 0.021634 | -0.033440 | 0.019653 | 22.491 | No |
| rs116866809 | 15 | 83697344 | T/C | -0.323521 | 0.069611 | 0.235772 | 0.151965 | 0.320934 | 0.142158 | 0.017131 | 0.045899 | -0.050915 | 0.093661 | 0.030568 | 0.088050 | 21.600 | No |

**Table S7:** Age at first birth → Diastolic blood pressure (7 SNPs, 0 at the stricter selection threshold)

| | | | | Exposure | | | | | | Outcome | | | | | | | |
|---|---|---|---|---|---|---|---|---|---|---|---|---|---|---|---|---|---|
| SNP | Chr | Position (bp) | EA/OA | $\hat{\gamma}_o$ | SE | $\hat{\gamma}_f$ | SE | $\hat{\gamma}_m$ | SE | $\hat{\beta}_o$ | SE | $\hat{\beta}_f$ | SE | $\hat{\beta}_m$ | SE | $F$ | Strict |
| rs75565180 | 5 | 77543358 | A/G | -0.245621 | 0.049292 | 0.236776 | 0.100586 | 0.211321 | 0.092928 | 0.057983 | 0.032001 | -0.080210 | 0.063821 | -0.026779 | 0.060008 | 24.830 | No |
| rs849078 | 7 | 156356481 | T/C | -0.075009 | 0.016374 | 0.103559 | 0.033875 | 0.040119 | 0.030722 | 0.014353 | 0.010563 | -0.025423 | 0.021226 | -0.001976 | 0.019290 | 20.985 | No |
| rs72704270 | 9 | 8107057 | T/C | 0.124850 | 0.025372 | -0.171025 | 0.051325 | -0.080334 | 0.047402 | -0.002794 | 0.016308 | -0.032430 | 0.032728 | 0.051497 | 0.030166 | 24.214 | No |
| rs716738 | 9 | 134696326 | C/T | 0.071939 | 0.015755 | -0.070813 | 0.032633 | -0.072139 | 0.030398 | -0.017817 | 0.010204 | 0.008919 | 0.020937 | 0.028198 | 0.019547 | 20.849 | No |
| rs61843844 | 10 | 32111198 | G/T | 0.195934 | 0.038657 | -0.156347 | 0.082499 | -0.195620 | 0.075767 | -0.018212 | 0.025040 | 0.050034 | 0.051478 | -0.023948 | 0.047413 | 25.690 | No |
| rs675796 | 12 | 118176857 | T/A | 0.077156 | 0.016269 | -0.048603 | 0.033685 | -0.095631 | 0.030479 | -0.002608 | 0.010528 | 0.005778 | 0.021063 | -0.001016 | 0.019199 | 22.491 | No |
| rs116866809 | 15 | 83697344 | T/C | -0.323521 | 0.069611 | 0.235772 | 0.151965 | 0.320934 | 0.142158 | -0.028023 | 0.044472 | 0.057387 | 0.091947 | 0.013073 | 0.086883 | 21.600 | No |

**Table S8:** Age at first birth → Drinks per week (7 SNPs, 0 at the stricter selection threshold)

| | | | | Exposure | | | | | | Outcome | | | | | | | |
|---|---|---|---|---|---|---|---|---|---|---|---|---|---|---|---|---|---|
| SNP | Chr | Position (bp) | EA/OA | $\hat{\gamma}_o$ | SE | $\hat{\gamma}_f$ | SE | $\hat{\gamma}_m$ | SE | $\hat{\beta}_o$ | SE | $\hat{\beta}_f$ | SE | $\hat{\beta}_m$ | SE | $F$ | Strict |
| rs75565180 | 5 | 77543358 | A/G | -0.245621 | 0.049292 | 0.236776 | 0.100586 | 0.211321 | 0.092928 | -0.080968 | 0.055281 | -0.098402 | 0.113328 | 0.194628 | 0.106468 | 24.830 | No |
| rs849078 | 7 | 156356481 | T/C | -0.075009 | 0.016374 | 0.103559 | 0.033875 | 0.040119 | 0.030722 | 0.009113 | 0.018641 | -0.026002 | 0.036972 | 0.008614 | 0.033576 | 20.985 | No |
| rs72704270 | 9 | 8107057 | T/C | 0.124850 | 0.025372 | -0.171025 | 0.051325 | -0.080334 | 0.047402 | 0.004382 | 0.028896 | -0.028899 | 0.059004 | 0.027927 | 0.054560 | 24.214 | No |
| rs716738 | 9 | 134696326 | C/T | 0.071939 | 0.015755 | -0.070813 | 0.032633 | -0.072139 | 0.030398 | 0.016993 | 0.018140 | -0.044407 | 0.036461 | 0.025515 | 0.034216 | 20.849 | No |
| rs61843844 | 10 | 32111198 | G/T | 0.195934 | 0.038657 | -0.156347 | 0.082499 | -0.195620 | 0.075767 | 0.011644 | 0.043907 | 0.148249 | 0.093397 | -0.155253 | 0.085453 | 25.690 | No |
| rs675796 | 12 | 118176857 | T/A | 0.077156 | 0.016269 | -0.048603 | 0.033685 | -0.095631 | 0.030479 | 0.005921 | 0.018724 | 0.021232 | 0.036621 | -0.020784 | 0.033331 | 22.491 | No |
| rs116866809 | 15 | 83697344 | T/C | -0.323521 | 0.069611 | 0.235772 | 0.151965 | 0.320934 | 0.142158 | -0.125872 | 0.079975 | 0.151903 | 0.169692 | 0.098654 | 0.155819 | 21.600 | No |

**Table S9:** Age at first birth → Eczema (7 SNPs, 0 at the stricter selection threshold)

| | | | | Exposure | | | | | | Outcome | | | | | | | |
|---|---|---|---|---|---|---|---|---|---|---|---|---|---|---|---|---|---|
| SNP | Chr | Position (bp) | EA/OA | $\hat{\gamma}_o$ | SE | $\hat{\gamma}_f$ | SE | $\hat{\gamma}_m$ | SE | $\hat{\beta}_o$ | SE | $\hat{\beta}_f$ | SE | $\hat{\beta}_m$ | SE | $F$ | Strict |
| rs75565180 | 5 | 77543358 | A/G | -0.245621 | 0.049292 | 0.236776 | 0.100586 | 0.211321 | 0.092928 | -0.006006 | 0.005883 | -0.000731 | 0.011627 | 0.015268 | 0.010947 | 24.830 | No |
| rs849078 | 7 | 156356481 | T/C | -0.075009 | 0.016374 | 0.103559 | 0.033875 | 0.040119 | 0.030722 | 0.001120 | 0.001974 | -0.009526 | 0.003914 | 0.007021 | 0.003529 | 20.985 | No |
| rs72704270 | 9 | 8107057 | T/C | 0.124850 | 0.025372 | -0.171025 | 0.051325 | -0.080334 | 0.047402 | 0.004476 | 0.003019 | -0.004279 | 0.005971 | -0.005892 | 0.005530 | 24.214 | No |
| rs716738 | 9 | 134696326 | C/T | 0.071939 | 0.015755 | -0.070813 | 0.032633 | -0.072139 | 0.030398 | 0.001729 | 0.001887 | -0.002552 | 0.003835 | 0.000870 | 0.003576 | 20.849 | No |
| rs61843844 | 10 | 32111198 | G/T | 0.195934 | 0.038657 | -0.156347 | 0.082499 | -0.195620 | 0.075767 | 0.000256 | 0.004657 | 0.000079 | 0.009439 | -0.002969 | 0.008697 | 25.690 | No |
| rs675796 | 12 | 118176857 | T/A | 0.077156 | 0.016269 | -0.048603 | 0.033685 | -0.095631 | 0.030479 | 0.000424 | 0.001964 | 0.001076 | 0.003864 | -0.001758 | 0.003508 | 22.491 | No |
| rs116866809 | 15 | 83697344 | T/C | -0.323521 | 0.069611 | 0.235772 | 0.151965 | 0.320934 | 0.142158 | 0.010818 | 0.008202 | -0.013597 | 0.016644 | -0.007533 | 0.015849 | 21.600 | No |

**Table S10:** Age at first birth → Educational attainment (7 SNPs, 0 at the stricter selection threshold)

| | | | | Exposure | | | | | | Outcome | | | | | | | |
|---|---|---|---|---|---|---|---|---|---|---|---|---|---|---|---|---|---|
| SNP | Chr | Position (bp) | EA/OA | $\hat{\gamma}_o$ | SE | $\hat{\gamma}_f$ | SE | $\hat{\gamma}_m$ | SE | $\hat{\beta}_o$ | SE | $\hat{\beta}_f$ | SE | $\hat{\beta}_m$ | SE | $F$ | Strict |
| rs75565180 | 5 | 77543358 | A/G | -0.245621 | 0.049292 | 0.236776 | 0.100586 | 0.211321 | 0.092928 | 0.006289 | 0.029381 | -0.036259 | 0.057656 | 0.019179 | 0.054320 | 24.830 | No |
| rs849078 | 7 | 156356481 | T/C | -0.075009 | 0.016374 | 0.103559 | 0.033875 | 0.040119 | 0.030722 | -0.001255 | 0.009608 | -0.018508 | 0.019126 | 0.018007 | 0.017435 | 20.985 | No |
| rs72704270 | 9 | 8107057 | T/C | 0.124850 | 0.025372 | -0.171025 | 0.051325 | -0.080334 | 0.047402 | 0.010753 | 0.014978 | -0.034610 | 0.029562 | 0.007931 | 0.027278 | 24.214 | No |
| rs716738 | 9 | 134696326 | C/T | 0.071939 | 0.015755 | -0.070813 | 0.032633 | -0.072139 | 0.030398 | 0.019654 | 0.009393 | -0.025871 | 0.018961 | -0.019210 | 0.017689 | 20.849 | No |
| rs61843844 | 10 | 32111198 | G/T | 0.195934 | 0.038657 | -0.156347 | 0.082499 | -0.195620 | 0.075767 | 0.008648 | 0.023066 | -0.026130 | 0.046801 | 0.019010 | 0.043096 | 25.690 | No |
| rs675796 | 12 | 118176857 | T/A | 0.077156 | 0.016269 | -0.048603 | 0.033685 | -0.095631 | 0.030479 | 0.006216 | 0.009575 | 0.000690 | 0.018984 | -0.014289 | 0.017367 | 22.491 | No |
| rs116866809 | 15 | 83697344 | T/C | -0.323521 | 0.069611 | 0.235772 | 0.151965 | 0.320934 | 0.142158 | -0.047274 | 0.040872 | 0.003266 | 0.083481 | 0.058843 | 0.078873 | 21.600 | No |

**Table S11:** Age at first birth → Ever smoked (7 SNPs, 0 at the stricter selection threshold)

| | | | | Exposure | | | | | | Outcome | | | | | | | |
|---|---|---|---|---|---|---|---|---|---|---|---|---|---|---|---|---|---|
| SNP | Chr | Position (bp) | EA/OA | $\hat{\gamma}_o$ | SE | $\hat{\gamma}_f$ | SE | $\hat{\gamma}_m$ | SE | $\hat{\beta}_o$ | SE | $\hat{\beta}_f$ | SE | $\hat{\beta}_m$ | SE | $F$ | Strict |
| rs75565180 | 5 | 77543358 | A/G | -0.245621 | 0.049292 | 0.236776 | 0.100586 | 0.211321 | 0.092928 | -0.008848 | 0.015744 | 0.036500 | 0.031442 | -0.009218 | 0.029492 | 24.830 | No |
| rs849078 | 7 | 156356481 | T/C | -0.075009 | 0.016374 | 0.103559 | 0.033875 | 0.040119 | 0.030722 | 0.007045 | 0.005208 | -0.012211 | 0.010447 | 0.000960 | 0.009482 | 20.985 | No |
| rs72704270 | 9 | 8107057 | T/C | 0.124850 | 0.025372 | -0.171025 | 0.051325 | -0.080334 | 0.047402 | -0.003962 | 0.007997 | 0.031063 | 0.016035 | -0.023713 | 0.014812 | 24.214 | No |
| rs716738 | 9 | 134696326 | C/T | 0.071939 | 0.015755 | -0.070813 | 0.032633 | -0.072139 | 0.030398 | 0.000948 | 0.005017 | -0.009550 | 0.010286 | 0.003834 | 0.009594 | 20.849 | No |
| rs61843844 | 10 | 32111198 | G/T | 0.195934 | 0.038657 | -0.156347 | 0.082499 | -0.195620 | 0.075767 | -0.041545 | 0.012359 | 0.044257 | 0.025439 | 0.039752 | 0.023419 | 25.690 | No |
| rs675796 | 12 | 118176857 | T/A | 0.077156 | 0.016269 | -0.048603 | 0.033685 | -0.095631 | 0.030479 | -0.006526 | 0.005184 | -0.000805 | 0.010379 | 0.017368 | 0.009442 | 22.491 | No |
| rs116866809 | 15 | 83697344 | T/C | -0.323521 | 0.069611 | 0.235772 | 0.151965 | 0.320934 | 0.142158 | 0.021078 | 0.021808 | 0.061007 | 0.045183 | -0.101459 | 0.042646 | 21.600 | No |

**Table S12:** Age at first birth → Ever used cannabis (7 SNPs, 0 at the stricter selection threshold)

| | | | | Exposure | | | | | | Outcome | | | | | | | |
|---|---|---|---|---|---|---|---|---|---|---|---|---|---|---|---|---|---|
| SNP | Chr | Position (bp) | EA/OA | $\hat{\gamma}_o$ | SE | $\hat{\gamma}_f$ | SE | $\hat{\gamma}_m$ | SE | $\hat{\beta}_o$ | SE | $\hat{\beta}_f$ | SE | $\hat{\beta}_m$ | SE | $F$ | Strict |
| rs75565180 | 5 | 77543358 | A/G | -0.245621 | 0.049292 | 0.236776 | 0.100586 | 0.211321 | 0.092928 | -0.010669 | 0.021570 | 0.000806 | 0.044334 | 0.020402 | 0.041663 | 24.830 | No |
| rs849078 | 7 | 156356481 | T/C | -0.075009 | 0.016374 | 0.103559 | 0.033875 | 0.040119 | 0.030722 | 0.000725 | 0.007267 | -0.019107 | 0.014472 | 0.016793 | 0.013143 | 20.985 | No |
| rs72704270 | 9 | 8107057 | T/C | 0.124850 | 0.025372 | -0.171025 | 0.051325 | -0.080334 | 0.047402 | -0.011349 | 0.011273 | 0.023268 | 0.023159 | -0.001989 | 0.021405 | 24.214 | No |
| rs716738 | 9 | 134696326 | C/T | 0.071939 | 0.015755 | -0.070813 | 0.032633 | -0.072139 | 0.030398 | 0.000964 | 0.007081 | -0.005664 | 0.014273 | -0.001997 | 0.013397 | 20.849 | No |
| rs61843844 | 10 | 32111198 | G/T | 0.195934 | 0.038657 | -0.156347 | 0.082499 | -0.195620 | 0.075767 | -0.018245 | 0.017122 | 0.026252 | 0.036538 | 0.018619 | 0.033446 | 25.690 | No |
| rs675796 | 12 | 118176857 | T/A | 0.077156 | 0.016269 | -0.048603 | 0.033685 | -0.095631 | 0.030479 | -0.000811 | 0.007301 | -0.019019 | 0.014333 | 0.024068 | 0.013044 | 22.491 | No |
| rs116866809 | 15 | 83697344 | T/C | -0.323521 | 0.069611 | 0.235772 | 0.151965 | 0.320934 | 0.142158 | 0.004798 | 0.031208 | -0.040640 | 0.066377 | 0.011351 | 0.060959 | 21.600 | No |

**Table S13:** Age at first birth $\rightarrow$ $\text{FEV}_1$ (7 SNPs, 0 at the stricter selection threshold)

| | | | | Exposure | | | | | | Outcome | | | | | | | |
|---|---|---|---|---|---|---|---|---|---|---|---|---|---|---|---|---|---|
| SNP | Chr | Position (bp) | EA/OA | $\hat{\gamma}_o$ | SE | $\hat{\gamma}_f$ | SE | $\hat{\gamma}_m$ | SE | $\hat{\beta}_o$ | SE | $\hat{\beta}_f$ | SE | $\hat{\beta}_m$ | SE | $F$ | Strict |
| rs75565180 | 5 | 77543358 | A/G | -0.245621 | 0.049292 | 0.236776 | 0.100586 | 0.211321 | 0.092928 | -0.002962 | 0.029631 | -0.027871 | 0.058486 | 0.058039 | 0.054754 | 24.830 | No |
| rs849078 | 7 | 156356481 | T/C | -0.075009 | 0.016374 | 0.103559 | 0.033875 | 0.040119 | 0.030722 | -0.001400 | 0.009851 | 0.006954 | 0.019568 | -0.010635 | 0.017753 | 20.985 | No |
| rs72704270 | 9 | 8107057 | T/C | 0.124850 | 0.025372 | -0.171025 | 0.051325 | -0.080334 | 0.047402 | -0.010068 | 0.015119 | 0.027701 | 0.029985 | -0.028662 | 0.027723 | 24.214 | No |
| rs716738 | 9 | 134696326 | C/T | 0.071939 | 0.015755 | -0.070813 | 0.032633 | -0.072139 | 0.030398 | -0.001160 | 0.009482 | -0.025645 | 0.019262 | 0.028675 | 0.017929 | 20.849 | No |
| rs61843844 | 10 | 32111198 | G/T | 0.195934 | 0.038657 | -0.156347 | 0.082499 | -0.195620 | 0.075767 | -0.011973 | 0.023304 | 0.099021 | 0.047775 | -0.051981 | 0.044179 | 25.690 | No |
| rs675796 | 12 | 118176857 | T/A | 0.077156 | 0.016269 | -0.048603 | 0.033685 | -0.095631 | 0.030479 | -0.006359 | 0.009797 | 0.023689 | 0.019417 | -0.005497 | 0.017667 | 22.491 | No |
| rs116866809 | 15 | 83697344 | T/C | -0.323521 | 0.069611 | 0.235772 | 0.151965 | 0.320934 | 0.142158 | 0.001116 | 0.041471 | 0.105562 | 0.084717 | -0.094547 | 0.079052 | 21.600 | No |

**Table S14:** Age at first birth $\rightarrow$ Hay fever (7 SNPs, 0 at the stricter selection threshold)

| | | | | Exposure | | | | | | Outcome | | | | | | | |
|---|---|---|---|---|---|---|---|---|---|---|---|---|---|---|---|---|---|
| SNP | Chr | Position (bp) | EA/OA | $\hat{\gamma}_o$ | SE | $\hat{\gamma}_f$ | SE | $\hat{\gamma}_m$ | SE | $\hat{\beta}_o$ | SE | $\hat{\beta}_f$ | SE | $\hat{\beta}_m$ | SE | $F$ | Strict |
| rs75565180 | 5 | 77543358 | A/G | -0.245621 | 0.049292 | 0.236776 | 0.100586 | 0.211321 | 0.092928 | -0.022014 | 0.012937 | 0.008823 | 0.026460 | 0.024634 | 0.025160 | 24.830 | No |
| rs849078 | 7 | 156356481 | T/C | -0.075009 | 0.016374 | 0.103559 | 0.033875 | 0.040119 | 0.030722 | 0.001736 | 0.004284 | -0.014051 | 0.008698 | 0.012244 | 0.007909 | 20.985 | No |
| rs72704270 | 9 | 8107057 | T/C | 0.124850 | 0.025372 | -0.171025 | 0.051325 | -0.080334 | 0.047402 | 0.006083 | 0.006550 | -0.010730 | 0.013237 | -0.000555 | 0.012228 | 24.214 | No |
| rs716738 | 9 | 134696326 | C/T | 0.071939 | 0.015755 | -0.070813 | 0.032633 | -0.072139 | 0.030398 | 0.001978 | 0.004115 | -0.003461 | 0.008531 | -0.000989 | 0.007979 | 20.849 | No |
| rs61843844 | 10 | 32111198 | G/T | 0.195934 | 0.038657 | -0.156347 | 0.082499 | -0.195620 | 0.075767 | -0.021222 | 0.010053 | 0.023043 | 0.020838 | 0.014019 | 0.019115 | 25.690 | No |
| rs675796 | 12 | 118176857 | T/A | 0.077156 | 0.016269 | -0.048603 | 0.033685 | -0.095631 | 0.030479 | 0.007186 | 0.004265 | -0.010593 | 0.008610 | -0.003397 | 0.007870 | 22.491 | No |
| rs116866809 | 15 | 83697344 | T/C | -0.323521 | 0.069611 | 0.235772 | 0.151965 | 0.320934 | 0.142158 | -0.001772 | 0.017702 | -0.033811 | 0.036642 | 0.037564 | 0.034269 | 21.600 | No |

**Table S15:** Age at first birth $\rightarrow$ HDL cholesterol (7 SNPs, 0 at the stricter selection threshold)

| | | | | Exposure | | | | | | Outcome | | | | | | | |
|---|---|---|---|---|---|---|---|---|---|---|---|---|---|---|---|---|---|
| SNP | Chr | Position (bp) | EA/OA | $\hat{\gamma}_o$ | SE | $\hat{\gamma}_f$ | SE | $\hat{\gamma}_m$ | SE | $\hat{\beta}_o$ | SE | $\hat{\beta}_f$ | SE | $\hat{\beta}_m$ | SE | $F$ | Strict |
| rs75565180 | 5 | 77543358 | A/G | -0.245621 | 0.049292 | 0.236776 | 0.100586 | 0.211321 | 0.092928 | -0.002774 | 0.033423 | -0.015967 | 0.066281 | 0.026898 | 0.062798 | 24.830 | No |
| rs849078 | 7 | 156356481 | T/C | -0.075009 | 0.016374 | 0.103559 | 0.033875 | 0.040119 | 0.030722 | -0.002102 | 0.011066 | 0.010419 | 0.022175 | -0.003465 | 0.020150 | 20.985 | No |
| rs72704270 | 9 | 8107057 | T/C | 0.124850 | 0.025372 | -0.171025 | 0.051325 | -0.080334 | 0.047402 | 0.014662 | 0.017126 | -0.021410 | 0.034261 | -0.003219 | 0.031587 | 24.214 | No |
| rs716738 | 9 | 134696326 | C/T | 0.071939 | 0.015755 | -0.070813 | 0.032633 | -0.072139 | 0.030398 | -0.014486 | 0.010714 | -0.029266 | 0.021836 | 0.063059 | 0.020389 | 20.849 | No |
| rs61843844 | 10 | 32111198 | G/T | 0.195934 | 0.038657 | -0.156347 | 0.082499 | -0.195620 | 0.075767 | 0.002578 | 0.026433 | 0.007287 | 0.054255 | -0.031753 | 0.049542 | 25.690 | No |
| rs675796 | 12 | 118176857 | T/A | 0.077156 | 0.016269 | -0.048603 | 0.033685 | -0.095631 | 0.030479 | -0.016365 | 0.011035 | 0.031691 | 0.022027 | 0.006104 | 0.020113 | 22.491 | No |
| rs116866809 | 15 | 83697344 | T/C | -0.323521 | 0.069611 | 0.235772 | 0.151965 | 0.320934 | 0.142158 | 0.035106 | 0.046413 | 0.030801 | 0.096572 | -0.065742 | 0.090896 | 21.600 | No |

**Table S16:** Age at first birth → Height (7 SNPs, 0 at the stricter selection threshold)

| | | | | Exposure | | | | | | Outcome | | | | | | | |
|---|---|---|---|---|---|---|---|---|---|---|---|---|---|---|---|---|---|
| SNP | Chr | Position (bp) | EA/OA | $\hat{\gamma}_o$ | SE | $\hat{\gamma}_f$ | SE | $\hat{\gamma}_m$ | SE | $\hat{\beta}_o$ | SE | $\hat{\beta}_f$ | SE | $\hat{\beta}_m$ | SE | $F$ | Strict |
| rs75565180 | 5 | 77543358 | A/G | -0.245621 | 0.049292 | 0.236776 | 0.100586 | 0.211321 | 0.092928 | -0.015126 | 0.026611 | 0.056978 | 0.051449 | 0.011955 | 0.048508 | 24.830 | No |
| rs849078 | 7 | 156356481 | T/C | -0.075009 | 0.016374 | 0.103559 | 0.033875 | 0.040119 | 0.030722 | 0.006922 | 0.008640 | -0.015624 | 0.017058 | 0.004048 | 0.015610 | 20.985 | No |
| rs72704270 | 9 | 8107057 | T/C | 0.124850 | 0.025372 | -0.171025 | 0.051325 | -0.080334 | 0.047402 | 0.010011 | 0.013512 | 0.028881 | 0.026450 | -0.053355 | 0.024452 | 24.214 | No |
| rs716738 | 9 | 134696326 | C/T | 0.071939 | 0.015755 | -0.070813 | 0.032633 | -0.072139 | 0.030398 | -0.001306 | 0.008502 | -0.014080 | 0.016987 | 0.018090 | 0.015870 | 20.849 | No |
| rs61843844 | 10 | 32111198 | G/T | 0.195934 | 0.038657 | -0.156347 | 0.082499 | -0.195620 | 0.075767 | 0.047411 | 0.020912 | -0.045217 | 0.042035 | -0.029644 | 0.038746 | 25.690 | No |
| rs675796 | 12 | 118176857 | T/A | 0.077156 | 0.016269 | -0.048603 | 0.033685 | -0.095631 | 0.030479 | -0.003048 | 0.008611 | 0.009571 | 0.016943 | -0.002755 | 0.015560 | 22.491 | No |
| rs116866809 | 15 | 83697344 | T/C | -0.323521 | 0.069611 | 0.235772 | 0.151965 | 0.320934 | 0.142158 | -0.081414 | 0.036928 | 0.112427 | 0.075018 | 0.011429 | 0.070677 | 21.600 | No |

**Table S17:** Age at first birth → Hourly income (7 SNPs, 0 at the stricter selection threshold)

| | | | | Exposure | | | | | | Outcome | | | | | | | |
|---|---|---|---|---|---|---|---|---|---|---|---|---|---|---|---|---|---|
| SNP | Chr | Position (bp) | EA/OA | $\hat{\gamma}_o$ | SE | $\hat{\gamma}_f$ | SE | $\hat{\gamma}_m$ | SE | $\hat{\beta}_o$ | SE | $\hat{\beta}_f$ | SE | $\hat{\beta}_m$ | SE | $F$ | Strict |
| rs75565180 | 5 | 77543358 | A/G | -0.245621 | 0.049292 | 0.236776 | 0.100586 | 0.211321 | 0.092928 | 0.031547 | 0.038527 | 0.044214 | 0.069708 | -0.101376 | 0.064874 | 24.830 | No |
| rs849078 | 7 | 156356481 | T/C | -0.075009 | 0.016374 | 0.103559 | 0.033875 | 0.040119 | 0.030722 | 0.006636 | 0.012706 | -0.024572 | 0.023377 | 0.017810 | 0.020850 | 20.985 | No |
| rs72704270 | 9 | 8107057 | T/C | 0.124850 | 0.025372 | -0.171025 | 0.051325 | -0.080334 | 0.047402 | -0.010971 | 0.019711 | -0.018257 | 0.035920 | 0.040345 | 0.032723 | 24.214 | No |
| rs716738 | 9 | 134696326 | C/T | 0.071939 | 0.015755 | -0.070813 | 0.032633 | -0.072139 | 0.030398 | 0.014206 | 0.012270 | -0.049230 | 0.022904 | 0.011765 | 0.021038 | 20.849 | No |
| rs61843844 | 10 | 32111198 | G/T | 0.195934 | 0.038657 | -0.156347 | 0.082499 | -0.195620 | 0.075767 | -0.025832 | 0.030441 | 0.055290 | 0.057122 | -0.003107 | 0.051455 | 25.690 | No |
| rs675796 | 12 | 118176857 | T/A | 0.077156 | 0.016269 | -0.048603 | 0.033685 | -0.095631 | 0.030479 | -0.001899 | 0.012732 | -0.015593 | 0.023283 | 0.010584 | 0.020821 | 22.491 | No |
| rs116866809 | 15 | 83697344 | T/C | -0.323521 | 0.069611 | 0.235772 | 0.151965 | 0.320934 | 0.142158 | -0.070163 | 0.053909 | 0.337422 | 0.101396 | -0.205412 | 0.093595 | 21.600 | No |

**Table S18:** Age at first birth → Household income (7 SNPs, 0 at the stricter selection threshold)

| | | | | Exposure | | | | | | Outcome | | | | | | | |
|---|---|---|---|---|---|---|---|---|---|---|---|---|---|---|---|---|---|
| SNP | Chr | Position (bp) | EA/OA | $\hat{\gamma}_o$ | SE | $\hat{\gamma}_f$ | SE | $\hat{\gamma}_m$ | SE | $\hat{\beta}_o$ | SE | $\hat{\beta}_f$ | SE | $\hat{\beta}_m$ | SE | $F$ | Strict |
| rs75565180 | 5 | 77543358 | A/G | -0.245621 | 0.049292 | 0.236776 | 0.100586 | 0.211321 | 0.092928 | 0.003909 | 0.031431 | 0.003200 | 0.061218 | -0.032910 | 0.057099 | 24.830 | No |
| rs849078 | 7 | 156356481 | T/C | -0.075009 | 0.016374 | 0.103559 | 0.033875 | 0.040119 | 0.030722 | -0.001278 | 0.010341 | -0.004846 | 0.020339 | 0.006032 | 0.018449 | 20.985 | No |
| rs72704270 | 9 | 8107057 | T/C | 0.124850 | 0.025372 | -0.171025 | 0.051325 | -0.080334 | 0.047402 | 0.016629 | 0.015987 | -0.052847 | 0.031240 | 0.019867 | 0.028770 | 24.214 | No |
| rs716738 | 9 | 134696326 | C/T | 0.071939 | 0.015755 | -0.070813 | 0.032633 | -0.072139 | 0.030398 | 0.013544 | 0.010018 | -0.043726 | 0.020041 | 0.013327 | 0.018646 | 20.849 | No |
| rs61843844 | 10 | 32111198 | G/T | 0.195934 | 0.038657 | -0.156347 | 0.082499 | -0.195620 | 0.075767 | 0.023354 | 0.024783 | -0.060857 | 0.049564 | 0.002715 | 0.045559 | 25.690 | No |
| rs675796 | 12 | 118176857 | T/A | 0.077156 | 0.016269 | -0.048603 | 0.033685 | -0.095631 | 0.030479 | -0.011236 | 0.010316 | 0.007864 | 0.020208 | 0.018280 | 0.018334 | 22.491 | No |
| rs116866809 | 15 | 83697344 | T/C | -0.323521 | 0.069611 | 0.235772 | 0.151965 | 0.320934 | 0.142158 | -0.009262 | 0.043839 | -0.025974 | 0.087643 | 0.007093 | 0.082517 | 21.600 | No |

**Table S19:** Age at first birth → Migraine (7 SNPs, 0 at the stricter selection threshold)

| | | | | Exposure | | | | | | Outcome | | | | | | | |
|---|---|---|---|---|---|---|---|---|---|---|---|---|---|---|---|---|---|
| SNP | Chr | Position (bp) | EA/OA | $\hat{\gamma}_o$ | SE | $\hat{\gamma}_f$ | SE | $\hat{\gamma}_m$ | SE | $\hat{\beta}_o$ | SE | $\hat{\beta}_f$ | SE | $\hat{\beta}_m$ | SE | $F$ | Strict |
| rs75565180 | 5 | 77543358 | A/G | -0.245621 | 0.049292 | 0.236776 | 0.100586 | 0.211321 | 0.092928 | 0.014507 | 0.010182 | -0.022742 | 0.020243 | 0.000020 | 0.018958 | 24.830 | No |
| rs849078 | 7 | 156356481 | T/C | -0.075009 | 0.016374 | 0.103559 | 0.033875 | 0.040119 | 0.030722 | 0.001869 | 0.003405 | -0.005296 | 0.006724 | 0.000128 | 0.006091 | 20.985 | No |
| rs72704270 | 9 | 8107057 | T/C | 0.124850 | 0.025372 | -0.171025 | 0.051325 | -0.080334 | 0.047402 | -0.000076 | 0.005206 | -0.002852 | 0.010335 | 0.002998 | 0.009532 | 24.214 | No |
| rs716738 | 9 | 134696326 | C/T | 0.071939 | 0.015755 | -0.070813 | 0.032633 | -0.072139 | 0.030398 | 0.002590 | 0.003259 | -0.002609 | 0.006629 | -0.000129 | 0.006179 | 20.849 | No |
| rs61843844 | 10 | 32111198 | G/T | 0.195934 | 0.038657 | -0.156347 | 0.082499 | -0.195620 | 0.075767 | -0.002147 | 0.008035 | 0.018186 | 0.016368 | -0.012673 | 0.015065 | 25.690 | No |
| rs675796 | 12 | 118176857 | T/A | 0.077156 | 0.016269 | -0.048603 | 0.033685 | -0.095631 | 0.030479 | 0.000288 | 0.003390 | 0.013442 | 0.006700 | -0.013902 | 0.006084 | 22.491 | No |
| rs116866809 | 15 | 83697344 | T/C | -0.323521 | 0.069611 | 0.235772 | 0.151965 | 0.320934 | 0.142158 | 0.001004 | 0.014199 | -0.019634 | 0.029219 | 0.021811 | 0.027534 | 21.600 | No |

**Table S20:** Age at first birth → Morningness (7 SNPs, 0 at the stricter selection threshold)

| | | | | Exposure | | | | | | Outcome | | | | | | | |
|---|---|---|---|---|---|---|---|---|---|---|---|---|---|---|---|---|---|
| SNP | Chr | Position (bp) | EA/OA | $\hat{\gamma}_o$ | SE | $\hat{\gamma}_f$ | SE | $\hat{\gamma}_m$ | SE | $\hat{\beta}_o$ | SE | $\hat{\beta}_f$ | SE | $\hat{\beta}_m$ | SE | $F$ | Strict |
| rs75565180 | 5 | 77543358 | A/G | -0.245621 | 0.049292 | 0.236776 | 0.100586 | 0.211321 | 0.092928 | -0.002619 | 0.032171 | -0.009161 | 0.063804 | 0.013944 | 0.059806 | 24.830 | No |
| rs849078 | 7 | 156356481 | T/C | -0.075009 | 0.016374 | 0.103559 | 0.033875 | 0.040119 | 0.030722 | 0.009690 | 0.010693 | -0.015467 | 0.021221 | -0.007030 | 0.019232 | 20.985 | No |
| rs72704270 | 9 | 8107057 | T/C | 0.124850 | 0.025372 | -0.171025 | 0.051325 | -0.080334 | 0.047402 | 0.001666 | 0.016353 | 0.013092 | 0.032517 | 0.004773 | 0.029997 | 24.214 | No |
| rs716738 | 9 | 134696326 | C/T | 0.071939 | 0.015755 | -0.070813 | 0.032633 | -0.072139 | 0.030398 | -0.000929 | 0.010261 | 0.047957 | 0.020848 | -0.040659 | 0.019436 | 20.849 | No |
| rs61843844 | 10 | 32111198 | G/T | 0.195934 | 0.038657 | -0.156347 | 0.082499 | -0.195620 | 0.075767 | -0.023725 | 0.025296 | 0.013033 | 0.051544 | 0.040373 | 0.047413 | 25.690 | No |
| rs675796 | 12 | 118176857 | T/A | 0.077156 | 0.016269 | -0.048603 | 0.033685 | -0.095631 | 0.030479 | 0.007018 | 0.010644 | 0.001286 | 0.021066 | -0.010267 | 0.019142 | 22.491 | No |
| rs116866809 | 15 | 83697344 | T/C | -0.323521 | 0.069611 | 0.235772 | 0.151965 | 0.320934 | 0.142158 | 0.066685 | 0.044589 | -0.190780 | 0.091659 | 0.072371 | 0.086227 | 21.600 | No |

**Table S21:** Age at first birth → Myopia (7 SNPs, 0 at the stricter selection threshold)

| | | | | Exposure | | | | | | Outcome | | | | | | | |
|---|---|---|---|---|---|---|---|---|---|---|---|---|---|---|---|---|---|
| SNP | Chr | Position (bp) | EA/OA | $\hat{\gamma}_o$ | SE | $\hat{\gamma}_f$ | SE | $\hat{\gamma}_m$ | SE | $\hat{\beta}_o$ | SE | $\hat{\beta}_f$ | SE | $\hat{\beta}_m$ | SE | $F$ | Strict |
| rs75565180 | 5 | 77543358 | A/G | -0.245621 | 0.049292 | 0.236776 | 0.100586 | 0.211321 | 0.092928 | 0.014120 | 0.024001 | 0.000650 | 0.041531 | -0.015550 | 0.038798 | 24.830 | No |
| rs849078 | 7 | 156356481 | T/C | -0.075009 | 0.016374 | 0.103559 | 0.033875 | 0.040119 | 0.030722 | -0.012323 | 0.007868 | 0.016988 | 0.013850 | 0.003555 | 0.012329 | 20.985 | No |
| rs72704270 | 9 | 8107057 | T/C | 0.124850 | 0.025372 | -0.171025 | 0.051325 | -0.080334 | 0.047402 | 0.022795 | 0.012224 | -0.021090 | 0.021295 | -0.028585 | 0.018988 | 24.214 | No |
| rs716738 | 9 | 134696326 | C/T | 0.071939 | 0.015755 | -0.070813 | 0.032633 | -0.072139 | 0.030398 | 0.002562 | 0.007548 | 0.012670 | 0.013557 | -0.017103 | 0.012454 | 20.849 | No |
| rs61843844 | 10 | 32111198 | G/T | 0.195934 | 0.038657 | -0.156347 | 0.082499 | -0.195620 | 0.075767 | -0.016540 | 0.018757 | 0.074421 | 0.033619 | -0.025196 | 0.030342 | 25.690 | No |
| rs675796 | 12 | 118176857 | T/A | 0.077156 | 0.016269 | -0.048603 | 0.033685 | -0.095631 | 0.030479 | -0.002182 | 0.007885 | -0.000656 | 0.013772 | 0.005194 | 0.012372 | 22.491 | No |
| rs116866809 | 15 | 83697344 | T/C | -0.323521 | 0.069611 | 0.235772 | 0.151965 | 0.320934 | 0.142158 | -0.007331 | 0.033713 | 0.013928 | 0.061066 | 0.001353 | 0.057341 | 21.600 | No |

**Table S22:** Age at first birth → Neuroticism (7 SNPs, 0 at the stricter selection threshold)

| | | | | Exposure | | | | | | Outcome | | | | | | | |
|---|---|---|---|---|---|---|---|---|---|---|---|---|---|---|---|---|---|
| SNP | Chr | Position (bp) | EA/OA | $\hat{\gamma}_o$ | SE | $\hat{\gamma}_f$ | SE | $\hat{\gamma}_m$ | SE | $\hat{\beta}_o$ | SE | $\hat{\beta}_f$ | SE | $\hat{\beta}_m$ | SE | $F$ | Strict |
| rs75565180 | 5 | 77543358 | A/G | -0.245621 | 0.049292 | 0.236776 | 0.100586 | 0.211321 | 0.092928 | 0.037508 | 0.035820 | -0.032751 | 0.069949 | -0.044231 | 0.065485 | 24.830 | No |
| rs849078 | 7 | 156356481 | T/C | -0.075009 | 0.016374 | 0.103559 | 0.033875 | 0.040119 | 0.030722 | 0.017456 | 0.011781 | -0.020196 | 0.023209 | -0.011904 | 0.020955 | 20.985 | No |
| rs72704270 | 9 | 8107057 | T/C | 0.124850 | 0.025372 | -0.171025 | 0.051325 | -0.080334 | 0.047402 | 0.008868 | 0.017989 | -0.015441 | 0.035244 | 0.021384 | 0.032360 | 24.214 | No |
| rs716738 | 9 | 134696326 | C/T | 0.071939 | 0.015755 | -0.070813 | 0.032633 | -0.072139 | 0.030398 | 0.005288 | 0.011328 | 0.011751 | 0.022789 | -0.016462 | 0.021225 | 20.849 | No |
| rs61843844 | 10 | 32111198 | G/T | 0.195934 | 0.038657 | -0.156347 | 0.082499 | -0.195620 | 0.075767 | 0.002992 | 0.027978 | 0.033882 | 0.056893 | -0.040917 | 0.052232 | 25.690 | No |
| rs675796 | 12 | 118176857 | T/A | 0.077156 | 0.016269 | -0.048603 | 0.033685 | -0.095631 | 0.030479 | -0.003414 | 0.011721 | -0.020275 | 0.022896 | 0.029635 | 0.020740 | 22.491 | No |
| rs116866809 | 15 | 83697344 | T/C | -0.323521 | 0.069611 | 0.235772 | 0.151965 | 0.320934 | 0.142158 | 0.019865 | 0.049636 | -0.008098 | 0.101583 | -0.051822 | 0.096532 | 21.600 | No |

**Table S23:** Age at first birth → Non-HDL cholesterol (7 SNPs, 0 at the stricter selection threshold)

| | | | | Exposure | | | | | | Outcome | | | | | | | |
|---|---|---|---|---|---|---|---|---|---|---|---|---|---|---|---|---|---|
| SNP | Chr | Position (bp) | EA/OA | $\hat{\gamma}_o$ | SE | $\hat{\gamma}_f$ | SE | $\hat{\gamma}_m$ | SE | $\hat{\beta}_o$ | SE | $\hat{\beta}_f$ | SE | $\hat{\beta}_m$ | SE | $F$ | Strict |
| rs75565180 | 5 | 77543358 | A/G | -0.245621 | 0.049292 | 0.236776 | 0.100586 | 0.211321 | 0.092928 | -0.024077 | 0.032529 | 0.120535 | 0.064304 | -0.080630 | 0.060804 | 24.830 | No |
| rs849078 | 7 | 156356481 | T/C | -0.075009 | 0.016374 | 0.103559 | 0.033875 | 0.040119 | 0.030722 | -0.003925 | 0.010739 | 0.013840 | 0.021512 | -0.010908 | 0.019560 | 20.985 | No |
| rs72704270 | 9 | 8107057 | T/C | 0.124850 | 0.025372 | -0.171025 | 0.051325 | -0.080334 | 0.047402 | 0.005016 | 0.016567 | -0.041200 | 0.033110 | 0.032423 | 0.030551 | 24.214 | No |
| rs716738 | 9 | 134696326 | C/T | 0.071939 | 0.015755 | -0.070813 | 0.032633 | -0.072139 | 0.030398 | 0.007086 | 0.010378 | -0.003420 | 0.021158 | -0.009586 | 0.019745 | 20.849 | No |
| rs61843844 | 10 | 32111198 | G/T | 0.195934 | 0.038657 | -0.156347 | 0.082499 | -0.195620 | 0.075767 | -0.019686 | 0.025558 | -0.019545 | 0.052707 | 0.048627 | 0.048272 | 25.690 | No |
| rs675796 | 12 | 118176857 | T/A | 0.077156 | 0.016269 | -0.048603 | 0.033685 | -0.095631 | 0.030479 | -0.002256 | 0.010681 | -0.026580 | 0.021316 | 0.025041 | 0.019446 | 22.491 | No |
| rs116866809 | 15 | 83697344 | T/C | -0.323521 | 0.069611 | 0.235772 | 0.151965 | 0.320934 | 0.142158 | -0.024618 | 0.045070 | 0.051586 | 0.092767 | 0.017056 | 0.087438 | 21.600 | No |

**Table S24:** Age at first birth → Number of children (7 SNPs, 0 at the stricter selection threshold)

| | | | | Exposure | | | | | | Outcome | | | | | | | |
|---|---|---|---|---|---|---|---|---|---|---|---|---|---|---|---|---|---|
| SNP | Chr | Position (bp) | EA/OA | $\hat{\gamma}_o$ | SE | $\hat{\gamma}_f$ | SE | $\hat{\gamma}_m$ | SE | $\hat{\beta}_o$ | SE | $\hat{\beta}_f$ | SE | $\hat{\beta}_m$ | SE | $F$ | Strict |
| rs75565180 | 5 | 77543358 | A/G | -0.245621 | 0.049292 | 0.236776 | 0.100586 | 0.211321 | 0.092928 | 0.021347 | 0.031869 | -0.052691 | 0.063217 | 0.018675 | 0.059252 | 24.830 | No |
| rs849078 | 7 | 156356481 | T/C | -0.075009 | 0.016374 | 0.103559 | 0.033875 | 0.040119 | 0.030722 | -0.018509 | 0.010582 | 0.043807 | 0.021028 | -0.008636 | 0.019064 | 20.985 | No |
| rs72704270 | 9 | 8107057 | T/C | 0.124850 | 0.025372 | -0.171025 | 0.051325 | -0.080334 | 0.047402 | 0.010375 | 0.016187 | 0.061515 | 0.032232 | -0.087882 | 0.029744 | 24.214 | No |
| rs716738 | 9 | 134696326 | C/T | 0.071939 | 0.015755 | -0.070813 | 0.032633 | -0.072139 | 0.030398 | 0.003650 | 0.010161 | -0.011682 | 0.020667 | 0.002713 | 0.019265 | 20.849 | No |
| rs61843844 | 10 | 32111198 | G/T | 0.195934 | 0.038657 | -0.156347 | 0.082499 | -0.195620 | 0.075767 | -0.068753 | 0.025044 | 0.022050 | 0.051171 | 0.077819 | 0.047063 | 25.690 | No |
| rs675796 | 12 | 118176857 | T/A | 0.077156 | 0.016269 | -0.048603 | 0.033685 | -0.095631 | 0.030479 | -0.013241 | 0.010534 | 0.005032 | 0.020875 | 0.025307 | 0.018968 | 22.491 | No |
| rs116866809 | 15 | 83697344 | T/C | -0.323521 | 0.069611 | 0.235772 | 0.151965 | 0.320934 | 0.142158 | 0.021328 | 0.044189 | 0.052358 | 0.091034 | -0.091146 | 0.085624 | 21.600 | No |

**Table S25:** Age at first birth $\rightarrow$ Self-rated health (7 SNPs, 0 at the stricter selection threshold)

| | | | | Exposure | | | | | | Outcome | | | | | | | |
|---|---|---|---|---|---|---|---|---|---|---|---|---|---|---|---|---|---|
| SNP | Chr | Position (bp) | EA/OA | $\hat{\gamma}_o$ | SE | $\hat{\gamma}_f$ | SE | $\hat{\gamma}_m$ | SE | $\hat{\beta}_o$ | SE | $\hat{\beta}_f$ | SE | $\hat{\beta}_m$ | SE | $F$ | Strict |
| rs75565180 | 5 | 77543358 | A/G | -0.245621 | 0.049292 | 0.236776 | 0.100586 | 0.211321 | 0.092928 | -0.003926 | 0.032028 | 0.047201 | 0.063396 | -0.060758 | 0.059517 | 24.830 | No |
| rs849078 | 7 | 156356481 | T/C | -0.075009 | 0.016374 | 0.103559 | 0.033875 | 0.040119 | 0.030722 | 0.007654 | 0.010617 | -0.006434 | 0.021081 | -0.009967 | 0.019116 | 20.985 | No |
| rs72704270 | 9 | 8107057 | T/C | 0.124850 | 0.025372 | -0.171025 | 0.051325 | -0.080334 | 0.047402 | 0.003817 | 0.016268 | -0.020404 | 0.032334 | 0.005844 | 0.029832 | 24.214 | No |
| rs716738 | 9 | 134696326 | C/T | 0.071939 | 0.015755 | -0.070813 | 0.032633 | -0.072139 | 0.030398 | 0.011357 | 0.010210 | -0.033375 | 0.020733 | 0.005850 | 0.019331 | 20.849 | No |
| rs61843844 | 10 | 32111198 | G/T | 0.195934 | 0.038657 | -0.156347 | 0.082499 | -0.195620 | 0.075767 | 0.024338 | 0.025195 | -0.051948 | 0.051283 | 0.012513 | 0.047153 | 25.690 | No |
| rs675796 | 12 | 118176857 | T/A | 0.077156 | 0.016269 | -0.048603 | 0.033685 | -0.095631 | 0.030479 | 0.000373 | 0.010566 | 0.012604 | 0.020935 | -0.014137 | 0.019034 | 22.491 | No |
| rs116866809 | 15 | 83697344 | T/C | -0.323521 | 0.069611 | 0.235772 | 0.151965 | 0.320934 | 0.142158 | 0.033836 | 0.044420 | -0.098691 | 0.091098 | 0.040232 | 0.085677 | 21.600 | No |

**Table S26:** Age at first birth $\rightarrow$ Subjective well-being (7 SNPs, 0 at the stricter selection threshold)

| | | | | Exposure | | | | | | Outcome | | | | | | | |
|---|---|---|---|---|---|---|---|---|---|---|---|---|---|---|---|---|---|
| SNP | Chr | Position (bp) | EA/OA | $\hat{\gamma}_o$ | SE | $\hat{\gamma}_f$ | SE | $\hat{\gamma}_m$ | SE | $\hat{\beta}_o$ | SE | $\hat{\beta}_f$ | SE | $\hat{\beta}_m$ | SE | $F$ | Strict |
| rs75565180 | 5 | 77543358 | A/G | -0.245621 | 0.049292 | 0.236776 | 0.100586 | 0.211321 | 0.092928 | 0.020454 | 0.052589 | 0.003982 | 0.104537 | -0.010084 | 0.098896 | 24.830 | No |
| rs849078 | 7 | 156356481 | T/C | -0.075009 | 0.016374 | 0.103559 | 0.033875 | 0.040119 | 0.030722 | -0.005546 | 0.017143 | 0.022582 | 0.033811 | 0.000679 | 0.031143 | 20.985 | No |
| rs72704270 | 9 | 8107057 | T/C | 0.124850 | 0.025372 | -0.171025 | 0.051325 | -0.080334 | 0.047402 | 0.020955 | 0.026267 | 0.022389 | 0.052426 | -0.061003 | 0.048078 | 24.214 | No |
| rs716738 | 9 | 134696326 | C/T | 0.071939 | 0.015755 | -0.070813 | 0.032633 | -0.072139 | 0.030398 | -0.018543 | 0.016318 | 0.004139 | 0.032576 | 0.028461 | 0.030437 | 20.849 | No |
| rs61843844 | 10 | 32111198 | G/T | 0.195934 | 0.038657 | -0.156347 | 0.082499 | -0.195620 | 0.075767 | -0.067367 | 0.040647 | 0.044676 | 0.082494 | 0.087045 | 0.076037 | 25.690 | No |
| rs675796 | 12 | 118176857 | T/A | 0.077156 | 0.016269 | -0.048603 | 0.033685 | -0.095631 | 0.030479 | -0.017275 | 0.016932 | 0.031754 | 0.033271 | 0.010861 | 0.030575 | 22.491 | No |
| rs116866809 | 15 | 83697344 | T/C | -0.323521 | 0.069611 | 0.235772 | 0.151965 | 0.320934 | 0.142158 | 0.028996 | 0.070492 | -0.192246 | 0.144585 | 0.131306 | 0.134316 | 21.600 | No |

**Table S27:** Age at first birth $\rightarrow$ Systolic blood pressure (7 SNPs, 0 at the stricter selection threshold)

| | | | | Exposure | | | | | | Outcome | | | | | | | |
|---|---|---|---|---|---|---|---|---|---|---|---|---|---|---|---|---|---|
| SNP | Chr | Position (bp) | EA/OA | $\hat{\gamma}_o$ | SE | $\hat{\gamma}_f$ | SE | $\hat{\gamma}_m$ | SE | $\hat{\beta}_o$ | SE | $\hat{\beta}_f$ | SE | $\hat{\beta}_m$ | SE | $F$ | Strict |
| rs75565180 | 5 | 77543358 | A/G | -0.245621 | 0.049292 | 0.236776 | 0.100586 | 0.211321 | 0.092928 | 0.014537 | 0.032000 | 0.012931 | 0.063665 | -0.018146 | 0.059858 | 24.830 | No |
| rs849078 | 7 | 156356481 | T/C | -0.075009 | 0.016374 | 0.103559 | 0.033875 | 0.040119 | 0.030722 | 0.009268 | 0.010565 | -0.020769 | 0.021176 | -0.001615 | 0.019239 | 20.985 | No |
| rs72704270 | 9 | 8107057 | T/C | 0.124850 | 0.025372 | -0.171025 | 0.051325 | -0.080334 | 0.047402 | -0.000454 | 0.016308 | -0.037417 | 0.032629 | 0.044230 | 0.030069 | 24.214 | No |
| rs716738 | 9 | 134696326 | C/T | 0.071939 | 0.015755 | -0.070813 | 0.032633 | -0.072139 | 0.030398 | -0.009941 | 0.010204 | 0.015167 | 0.020879 | 0.008703 | 0.019491 | 20.849 | No |
| rs61843844 | 10 | 32111198 | G/T | 0.195934 | 0.038657 | -0.156347 | 0.082499 | -0.195620 | 0.075767 | 0.016845 | 0.025057 | -0.026040 | 0.051329 | -0.034153 | 0.047264 | 25.690 | No |
| rs675796 | 12 | 118176857 | T/A | 0.077156 | 0.016269 | -0.048603 | 0.033685 | -0.095631 | 0.030479 | 0.006106 | 0.010529 | 0.005601 | 0.021007 | -0.014752 | 0.019141 | 22.491 | No |
| rs116866809 | 15 | 83697344 | T/C | -0.323521 | 0.069611 | 0.235772 | 0.151965 | 0.320934 | 0.142158 | -0.036347 | 0.044428 | 0.113802 | 0.091718 | -0.008860 | 0.086658 | 21.600 | No |

### Age at menarche

**Table S28:** Age at menarche $\rightarrow$ Age at first birth (14 SNPs, 0 at the stricter selection threshold)

| | | | | Exposure | | | | | | Outcome | | | | | | | |
|---|---|---|---|---|---|---|---|---|---|---|---|---|---|---|---|---|---|
| SNP | Chr | Position (bp) | EA/OA | $\hat{\gamma}_o$ | SE | $\hat{\gamma}_f$ | SE | $\hat{\gamma}_m$ | SE | $\hat{\beta}_o$ | SE | $\hat{\beta}_f$ | SE | $\hat{\beta}_m$ | SE | $F$ | Strict |
| rs113385727 | 1 | 72572991 | G/A | 0.132790 | 0.028667 | -0.116167 | 0.055722 | -0.096622 | 0.050523 | 0.029603 | 0.033348 | -0.020509 | 0.068660 | 0.006571 | 0.062825 | 21.457 | No |
| rs5026930 | 2 | 142341359 | G/A | -0.066080 | 0.014301 | 0.065565 | 0.028271 | 0.022760 | 0.025473 | 0.001665 | 0.016591 | 0.024019 | 0.034617 | -0.030497 | 0.031464 | 21.350 | No |
| rs9852717 | 3 | 20710007 | G/T | -0.086781 | 0.016162 | 0.088964 | 0.031765 | 0.066024 | 0.028613 | -0.003978 | 0.018823 | -0.014943 | 0.038785 | 0.024894 | 0.034962 | 28.831 | No |
| rs10053804 | 5 | 135638229 | T/G | 0.066746 | 0.014608 | -0.059314 | 0.028920 | -0.051532 | 0.025935 | -0.012812 | 0.016988 | -0.027146 | 0.035202 | 0.055818 | 0.032013 | 20.877 | No |
| rs851044 | 6 | 35972766 | A/G | 0.064364 | 0.013747 | -0.116116 | 0.027324 | -0.001891 | 0.024652 | 0.006387 | 0.015930 | -0.012511 | 0.033560 | 0.012879 | 0.030315 | 21.921 | No |
| rs314267 | 6 | 105419990 | C/T | -0.079009 | 0.014572 | -0.006674 | 0.029310 | -0.004832 | 0.026575 | -0.001054 | 0.016963 | 0.069653 | 0.035681 | -0.073602 | 0.032501 | 29.398 | No |
| rs73149081 | 7 | 78332992 | T/C | -0.209610 | 0.044056 | 0.165774 | 0.089985 | 0.248588 | 0.084287 | -0.038029 | 0.053258 | 0.093410 | 0.116709 | -0.063923 | 0.104803 | 22.637 | No |
| rs12352703 | 9 | 108917266 | T/G | -0.076675 | 0.014958 | 0.018421 | 0.030098 | 0.007069 | 0.027037 | 0.017095 | 0.017405 | -0.067452 | 0.036935 | 0.025583 | 0.033548 | 26.276 | No |
| rs905884 | 10 | 76995904 | G/T | -0.103529 | 0.022083 | 0.108929 | 0.045026 | 0.069092 | 0.040857 | -0.031567 | 0.025702 | -0.013280 | 0.054722 | 0.059795 | 0.049745 | 21.979 | No |
| rs111869779 | 10 | 125956902 | G/T | -0.165835 | 0.032724 | 0.182307 | 0.066603 | 0.136401 | 0.061285 | -0.015833 | 0.037928 | -0.052038 | 0.081653 | 0.113956 | 0.076621 | 25.681 | No |
| rs80030908 | 13 | 55159898 | A/G | 0.259152 | 0.052739 | -0.302948 | 0.104780 | -0.205756 | 0.097944 | 0.039763 | 0.059630 | 0.043774 | 0.136366 | -0.103326 | 0.131554 | 24.146 | No |
| rs2967270 | 16 | 49178302 | C/T | -0.073733 | 0.015901 | 0.040895 | 0.031513 | 0.081467 | 0.028708 | -0.006337 | 0.018627 | 0.023004 | 0.037974 | -0.017346 | 0.034824 | 21.502 | No |
| rs9956387 | 18 | 44773382 | T/A | 0.066716 | 0.013856 | -0.053019 | 0.027703 | -0.011524 | 0.024976 | -0.009092 | 0.016187 | 0.004532 | 0.034234 | 0.033808 | 0.030951 | 23.184 | No |
| rs58970950 | 20 | 57164391 | C/A | -0.103746 | 0.021418 | 0.107286 | 0.042910 | 0.112190 | 0.039268 | 0.015627 | 0.024968 | -0.019969 | 0.052775 | -0.008672 | 0.048924 | 23.463 | No |

**Table S29:** Age at menarche $\rightarrow$ Asthma (14 SNPs, 0 at the stricter selection threshold)

| | | | | Exposure | | | | | | Outcome | | | | | | | |
|---|---|---|---|---|---|---|---|---|---|---|---|---|---|---|---|---|---|
| SNP | Chr | Position (bp) | EA/OA | $\hat{\gamma}_o$ | SE | $\hat{\gamma}_f$ | SE | $\hat{\gamma}_m$ | SE | $\hat{\beta}_o$ | SE | $\hat{\beta}_f$ | SE | $\hat{\beta}_m$ | SE | $F$ | Strict |
| rs113385727 | 1 | 72572991 | G/A | 0.132790 | 0.028667 | -0.116167 | 0.055722 | -0.096622 | 0.050523 | 0.000758 | 0.007980 | -0.000848 | 0.015906 | -0.003557 | 0.014646 | 21.457 | No |
| rs5026930 | 2 | 142341359 | G/A | -0.066080 | 0.014301 | 0.065565 | 0.028271 | 0.022760 | 0.025473 | 0.004781 | 0.004038 | -0.002263 | 0.008117 | -0.005741 | 0.007367 | 21.350 | No |
| rs9852717 | 3 | 20710007 | G/T | -0.086781 | 0.016162 | 0.088964 | 0.031765 | 0.066024 | 0.028613 | 0.003034 | 0.004558 | -0.009705 | 0.009037 | 0.004239 | 0.008272 | 28.831 | No |
| rs10053804 | 5 | 135638229 | T/G | 0.066746 | 0.014608 | -0.059314 | 0.028920 | -0.051532 | 0.025935 | -0.000663 | 0.004123 | 0.004577 | 0.008253 | -0.004047 | 0.007483 | 20.877 | No |
| rs851044 | 6 | 35972766 | A/G | 0.064364 | 0.013747 | -0.116116 | 0.027324 | -0.001891 | 0.024652 | 0.003598 | 0.003899 | 0.003976 | 0.007794 | -0.008839 | 0.007104 | 21.921 | No |
| rs314267 | 6 | 105419990 | C/T | -0.079009 | 0.014572 | -0.006674 | 0.029310 | -0.004832 | 0.026575 | -0.000366 | 0.004106 | 0.002918 | 0.008262 | -0.000272 | 0.007564 | 29.398 | No |
| rs73149081 | 7 | 78332992 | T/C | -0.209610 | 0.044056 | 0.165774 | 0.089985 | 0.248588 | 0.084287 | 0.000416 | 0.012352 | -0.019592 | 0.025136 | 0.017549 | 0.023120 | 22.637 | No |
| rs12352703 | 9 | 108917266 | T/G | -0.076675 | 0.014958 | 0.018421 | 0.030098 | 0.007069 | 0.027037 | 0.001793 | 0.004233 | -0.002946 | 0.008453 | 0.000972 | 0.007647 | 26.276 | No |
| rs905884 | 10 | 76995904 | G/T | -0.103529 | 0.022083 | 0.108929 | 0.045026 | 0.069092 | 0.040857 | 0.007409 | 0.006269 | -0.005297 | 0.012833 | -0.004783 | 0.011814 | 21.979 | No |
| rs111869779 | 10 | 125956902 | G/T | -0.165835 | 0.032724 | 0.182307 | 0.066603 | 0.136401 | 0.061285 | 0.012221 | 0.009201 | -0.040949 | 0.018760 | 0.018610 | 0.017566 | 25.681 | No |
| rs80030908 | 13 | 55159898 | A/G | 0.259152 | 0.052739 | -0.302948 | 0.104780 | -0.205756 | 0.097944 | -0.007095 | 0.014699 | 0.019668 | 0.029311 | -0.007056 | 0.027452 | 24.146 | No |
| rs2967270 | 16 | 49178302 | C/T | -0.073733 | 0.015901 | 0.040895 | 0.031513 | 0.081467 | 0.028708 | 0.011138 | 0.004450 | -0.011895 | 0.008964 | -0.009986 | 0.008216 | 21.502 | No |
| rs9956387 | 18 | 44773382 | T/A | 0.066716 | 0.013856 | -0.053019 | 0.027703 | -0.011524 | 0.024976 | -0.003476 | 0.003927 | 0.005043 | 0.007911 | -0.001712 | 0.007178 | 23.184 | No |
| rs58970950 | 20 | 57164391 | C/A | -0.103746 | 0.021418 | 0.107286 | 0.042910 | 0.112190 | 0.039268 | 0.011368 | 0.006052 | -0.025678 | 0.012157 | 0.002391 | 0.011148 | 23.463 | No |

**Table S30:** Age at menarche $\rightarrow$ BMI (14 SNPs, 0 at the stricter selection threshold)

| | | | | Exposure | | | | | | Outcome | | | | | | | |
|---|---|---|---|---|---|---|---|---|---|---|---|---|---|---|---|---|---|
| SNP | Chr | Position (bp) | EA/OA | $\hat{\gamma}_o$ | SE | $\hat{\gamma}_f$ | SE | $\hat{\gamma}_m$ | SE | $\hat{\beta}_o$ | SE | $\hat{\beta}_f$ | SE | $\hat{\beta}_m$ | SE | $F$ | Strict |
| rs113385727 | 1 | 72572991 | G/A | 0.132790 | 0.028667 | -0.116167 | 0.055722 | -0.096622 | 0.050523 | -0.001047 | 0.020725 | -0.007375 | 0.041485 | -0.028302 | 0.038317 | 21.457 | No |
| rs5026930 | 2 | 142341359 | G/A | -0.066080 | 0.014301 | 0.065565 | 0.028271 | 0.022760 | 0.025473 | 0.006280 | 0.010396 | -0.007674 | 0.021102 | 0.011819 | 0.019219 | 21.350 | No |
| rs9852717 | 3 | 20710007 | G/T | -0.086781 | 0.016162 | 0.088964 | 0.031765 | 0.066024 | 0.028613 | -0.011261 | 0.011764 | -0.011671 | 0.023532 | 0.048688 | 0.021604 | 28.831 | No |
| rs10053804 | 5 | 135638229 | T/G | 0.066746 | 0.014608 | -0.059314 | 0.028920 | -0.051532 | 0.025935 | -0.008229 | 0.010607 | -0.008169 | 0.021508 | 0.018206 | 0.019577 | 20.877 | No |
| rs851044 | 6 | 35972766 | A/G | 0.064364 | 0.013747 | -0.116116 | 0.027324 | -0.001891 | 0.024652 | -0.010508 | 0.010009 | 0.025150 | 0.020300 | -0.006572 | 0.018572 | 21.921 | No |
| rs314267 | 6 | 105419990 | C/T | -0.079009 | 0.014572 | -0.006674 | 0.029310 | -0.004832 | 0.026575 | 0.005338 | 0.010583 | -0.017089 | 0.021529 | 0.024228 | 0.019775 | 29.398 | No |
| rs73149081 | 7 | 78332992 | T/C | -0.209610 | 0.044056 | 0.165774 | 0.089985 | 0.248588 | 0.084287 | 0.036748 | 0.032155 | -0.085897 | 0.066016 | 0.026288 | 0.060640 | 22.637 | No |
| rs12352703 | 9 | 108917266 | T/G | -0.076675 | 0.014958 | 0.018421 | 0.030098 | 0.007069 | 0.027037 | 0.004208 | 0.010903 | -0.009390 | 0.022006 | 0.018488 | 0.019970 | 26.276 | No |
| rs905884 | 10 | 76995904 | G/T | -0.103529 | 0.022083 | 0.108929 | 0.045026 | 0.069092 | 0.040857 | 0.022955 | 0.016262 | -0.020072 | 0.033518 | -0.010705 | 0.030914 | 21.979 | No |
| rs111869779 | 10 | 125956902 | G/T | -0.165835 | 0.032724 | 0.182307 | 0.066603 | 0.136401 | 0.061285 | 0.038442 | 0.024000 | -0.101482 | 0.049061 | 0.040261 | 0.046056 | 25.681 | No |
| rs80030908 | 13 | 55159898 | A/G | 0.259152 | 0.052739 | -0.302948 | 0.104780 | -0.205756 | 0.097944 | -0.058426 | 0.038347 | -0.072261 | 0.077170 | 0.161569 | 0.072251 | 24.146 | No |
| rs2967270 | 16 | 49178302 | C/T | -0.073733 | 0.015901 | 0.040895 | 0.031513 | 0.081467 | 0.028708 | 0.001568 | 0.011496 | 0.000295 | 0.023421 | -0.004672 | 0.021514 | 21.502 | No |
| rs9956387 | 18 | 44773382 | T/A | 0.066716 | 0.013856 | -0.053019 | 0.027703 | -0.011524 | 0.024976 | -0.013950 | 0.010090 | 0.011923 | 0.020593 | -0.003916 | 0.018767 | 23.184 | No |
| rs58970950 | 20 | 57164391 | C/A | -0.103746 | 0.021418 | 0.107286 | 0.042910 | 0.112190 | 0.039268 | -0.013301 | 0.015733 | 0.026522 | 0.031795 | 0.011215 | 0.029210 | 23.463 | No |

**Table S31:** Age at menarche $\rightarrow$ Cigarettes per day (14 SNPs, 0 at the stricter selection threshold)

| | | | | Exposure | | | | | | Outcome | | | | | | | |
|---|---|---|---|---|---|---|---|---|---|---|---|---|---|---|---|---|---|
| SNP | Chr | Position (bp) | EA/OA | $\hat{\gamma}_o$ | SE | $\hat{\gamma}_f$ | SE | $\hat{\gamma}_m$ | SE | $\hat{\beta}_o$ | SE | $\hat{\beta}_f$ | SE | $\hat{\beta}_m$ | SE | $F$ | Strict |
| rs113385727 | 1 | 72572991 | G/A | 0.132790 | 0.028667 | -0.116167 | 0.055722 | -0.096622 | 0.050523 | -0.022258 | 0.038914 | 0.042506 | 0.082190 | -0.020445 | 0.074950 | 21.457 | No |
| rs5026930 | 2 | 142341359 | G/A | -0.066080 | 0.014301 | 0.065565 | 0.028271 | 0.022760 | 0.025473 | 0.008075 | 0.019459 | -0.078215 | 0.041371 | 0.062134 | 0.037738 | 21.350 | No |
| rs9852717 | 3 | 20710007 | G/T | -0.086781 | 0.016162 | 0.088964 | 0.031765 | 0.066024 | 0.028613 | 0.006197 | 0.022070 | -0.029499 | 0.046205 | 0.020049 | 0.042767 | 28.831 | No |
| rs10053804 | 5 | 135638229 | T/G | 0.066746 | 0.014608 | -0.059314 | 0.028920 | -0.051532 | 0.025935 | 0.014244 | 0.019999 | -0.018528 | 0.042764 | -0.001735 | 0.038569 | 20.877 | No |
| rs851044 | 6 | 35972766 | A/G | 0.064364 | 0.013747 | -0.116116 | 0.027324 | -0.001891 | 0.024652 | -0.013007 | 0.018841 | 0.025154 | 0.039526 | 0.002990 | 0.035786 | 21.921 | No |
| rs314267 | 6 | 105419990 | C/T | -0.079009 | 0.014572 | -0.006674 | 0.029310 | -0.004832 | 0.026575 | 0.013131 | 0.019789 | 0.006459 | 0.042246 | -0.042526 | 0.039036 | 29.398 | No |
| rs73149081 | 7 | 78332992 | T/C | -0.209610 | 0.044056 | 0.165774 | 0.089985 | 0.248588 | 0.084287 | 0.082584 | 0.057326 | -0.171793 | 0.123642 | 0.001267 | 0.113199 | 22.637 | No |
| rs12352703 | 9 | 108917266 | T/G | -0.076675 | 0.014958 | 0.018421 | 0.030098 | 0.007069 | 0.027037 | -0.016264 | 0.020572 | 0.004423 | 0.042843 | 0.011487 | 0.038758 | 26.276 | No |
| rs905884 | 10 | 76995904 | G/T | -0.103529 | 0.022083 | 0.108929 | 0.045026 | 0.069092 | 0.040857 | 0.017160 | 0.030287 | -0.126442 | 0.066893 | 0.096667 | 0.061898 | 21.979 | No |
| rs111869779 | 10 | 125956902 | G/T | -0.165835 | 0.032724 | 0.182307 | 0.066603 | 0.136401 | 0.061285 | 0.037769 | 0.044944 | 0.046356 | 0.095425 | -0.127318 | 0.089233 | 25.681 | No |
| rs80030908 | 13 | 55159898 | A/G | 0.259152 | 0.052739 | -0.302948 | 0.104780 | -0.205756 | 0.097944 | -0.208615 | 0.070625 | 0.064660 | 0.143418 | 0.329869 | 0.141135 | 24.146 | No |
| rs2967270 | 16 | 49178302 | C/T | -0.073733 | 0.015901 | 0.040895 | 0.031513 | 0.081467 | 0.028708 | 0.039415 | 0.021553 | -0.081336 | 0.046249 | 0.011150 | 0.042471 | 21.502 | No |
| rs9956387 | 18 | 44773382 | T/A | 0.066716 | 0.013856 | -0.053019 | 0.027703 | -0.011524 | 0.024976 | 0.012086 | 0.019050 | 0.025495 | 0.040034 | -0.049047 | 0.036344 | 23.184 | No |
| rs58970950 | 20 | 57164391 | C/A | -0.103746 | 0.021418 | 0.107286 | 0.042910 | 0.112190 | 0.039268 | 0.042545 | 0.029481 | -0.056739 | 0.062843 | -0.015658 | 0.058402 | 23.463 | No |

**Table S32:** Age at menarche → Cognitive performance (14 SNPs, 0 at the stricter selection threshold)

| | | | | Exposure | | | | | | Outcome | | | | | | | |
|---|---|---|---|---|---|---|---|---|---|---|---|---|---|---|---|---|---|
| SNP | Chr | Position (bp) | EA/OA | $\hat{\gamma}_o$ | SE | $\hat{\gamma}_f$ | SE | $\hat{\gamma}_m$ | SE | $\hat{\beta}_o$ | SE | $\hat{\beta}_f$ | SE | $\hat{\beta}_m$ | SE | $F$ | Strict |
| rs113385727 | 1 | 72572991 | G/A | 0.132790 | 0.028667 | -0.116167 | 0.055722 | -0.096622 | 0.050523 | -0.037448 | 0.034085 | 0.068901 | 0.067381 | 0.005665 | 0.061870 | 21.457 | No |
| rs5026930 | 2 | 142341359 | G/A | -0.066080 | 0.014301 | 0.065565 | 0.028271 | 0.022760 | 0.025473 | 0.003547 | 0.016971 | -0.005681 | 0.033315 | -0.005740 | 0.030537 | 21.350 | No |
| rs9852717 | 3 | 20710007 | G/T | -0.086781 | 0.016162 | 0.088964 | 0.031765 | 0.066024 | 0.028613 | 0.004869 | 0.018973 | 0.005077 | 0.036969 | -0.010727 | 0.034635 | 28.831 | No |
| rs10053804 | 5 | 135638229 | T/G | 0.066746 | 0.014608 | -0.059314 | 0.028920 | -0.051532 | 0.025935 | -0.005235 | 0.017168 | -0.036005 | 0.033612 | 0.058060 | 0.031051 | 20.877 | No |
| rs851044 | 6 | 35972766 | A/G | 0.064364 | 0.013747 | -0.116116 | 0.027324 | -0.001891 | 0.024652 | 0.009397 | 0.016327 | 0.028234 | 0.032261 | -0.039049 | 0.029786 | 21.921 | No |
| rs314267 | 6 | 105419990 | C/T | -0.079009 | 0.014572 | -0.006674 | 0.029310 | -0.004832 | 0.026575 | -0.000996 | 0.017206 | 0.012897 | 0.034075 | -0.018572 | 0.031433 | 29.398 | No |
| rs73149081 | 7 | 78332992 | T/C | -0.209610 | 0.044056 | 0.165774 | 0.089985 | 0.248588 | 0.084287 | -0.035085 | 0.051811 | -0.045929 | 0.099711 | 0.089098 | 0.096896 | 22.637 | No |
| rs12352703 | 9 | 108917266 | T/G | -0.076675 | 0.014958 | 0.018421 | 0.030098 | 0.007069 | 0.027037 | -0.004665 | 0.017516 | 0.016954 | 0.034766 | -0.015132 | 0.031969 | 26.276 | No |
| rs905884 | 10 | 76995904 | G/T | -0.103529 | 0.022083 | 0.108929 | 0.045026 | 0.069092 | 0.040857 | 0.039320 | 0.026105 | 0.014337 | 0.055323 | -0.071325 | 0.050708 | 21.979 | No |
| rs111869779 | 10 | 125956902 | G/T | -0.165835 | 0.032724 | 0.182307 | 0.066603 | 0.136401 | 0.061285 | -0.069776 | 0.037963 | 0.290021 | 0.074994 | -0.129281 | 0.071122 | 25.681 | No |
| rs80030908 | 13 | 55159898 | A/G | 0.259152 | 0.052739 | -0.302948 | 0.104780 | -0.205756 | 0.097944 | 0.039323 | 0.062084 | -0.048615 | 0.123426 | -0.069846 | 0.118700 | 24.146 | No |
| rs2967270 | 16 | 49178302 | C/T | -0.073733 | 0.015901 | 0.040895 | 0.031513 | 0.081467 | 0.028708 | 0.008742 | 0.018559 | -0.005245 | 0.036699 | -0.001114 | 0.034236 | 21.502 | No |
| rs9956387 | 18 | 44773382 | T/A | 0.066716 | 0.013856 | -0.053019 | 0.027703 | -0.011524 | 0.024976 | 0.002775 | 0.016280 | -0.010949 | 0.032628 | 0.019967 | 0.030067 | 23.184 | No |
| rs58970950 | 20 | 57164391 | C/A | -0.103746 | 0.021418 | 0.107286 | 0.042910 | 0.112190 | 0.039268 | -0.027299 | 0.025162 | 0.056273 | 0.050161 | -0.028874 | 0.046478 | 23.463 | No |

**Table S33:** Age at menarche → Depressive symptoms (14 SNPs, 0 at the stricter selection threshold)

| | | | | Exposure | | | | | | Outcome | | | | | | | |
|---|---|---|---|---|---|---|---|---|---|---|---|---|---|---|---|---|---|
| SNP | Chr | Position (bp) | EA/OA | $\hat{\gamma}_o$ | SE | $\hat{\gamma}_f$ | SE | $\hat{\gamma}_m$ | SE | $\hat{\beta}_o$ | SE | $\hat{\beta}_f$ | SE | $\hat{\beta}_m$ | SE | $F$ | Strict |
| rs113385727 | 1 | 72572991 | G/A | 0.132790 | 0.028667 | -0.116167 | 0.055722 | -0.096622 | 0.050523 | 0.026430 | 0.022200 | -0.017947 | 0.044332 | -0.059078 | 0.040833 | 21.457 | No |
| rs5026930 | 2 | 142341359 | G/A | -0.066080 | 0.014301 | 0.065565 | 0.028271 | 0.022760 | 0.025473 | 0.004043 | 0.011229 | -0.033087 | 0.022517 | 0.020489 | 0.020424 | 21.350 | No |
| rs9852717 | 3 | 20710007 | G/T | -0.086781 | 0.016162 | 0.088964 | 0.031765 | 0.066024 | 0.028613 | 0.013334 | 0.012697 | -0.025428 | 0.025103 | 0.005148 | 0.022995 | 28.831 | No |
| rs10053804 | 5 | 135638229 | T/G | 0.066746 | 0.014608 | -0.059314 | 0.028920 | -0.051532 | 0.025935 | 0.031327 | 0.011456 | -0.046662 | 0.022979 | -0.006525 | 0.020850 | 20.877 | No |
| rs851044 | 6 | 35972766 | A/G | 0.064364 | 0.013747 | -0.116116 | 0.027324 | -0.001891 | 0.024652 | 0.004101 | 0.010850 | -0.015008 | 0.021618 | 0.008802 | 0.019686 | 21.921 | No |
| rs314267 | 6 | 105419990 | C/T | -0.079009 | 0.014572 | -0.006674 | 0.029310 | -0.004832 | 0.026575 | 0.012745 | 0.011419 | -0.026708 | 0.023001 | 0.011512 | 0.021060 | 29.398 | No |
| rs73149081 | 7 | 78332992 | T/C | -0.209610 | 0.044056 | 0.165774 | 0.089985 | 0.248588 | 0.084287 | 0.017949 | 0.034275 | -0.022462 | 0.070436 | -0.009368 | 0.064539 | 22.637 | No |
| rs12352703 | 9 | 108917266 | T/G | -0.076675 | 0.014958 | 0.018421 | 0.030098 | 0.007069 | 0.027037 | -0.011720 | 0.011742 | 0.027242 | 0.023488 | -0.004702 | 0.021245 | 26.276 | No |
| rs905884 | 10 | 76995904 | G/T | -0.103529 | 0.022083 | 0.108929 | 0.045026 | 0.069092 | 0.040857 | 0.006116 | 0.017501 | -0.014721 | 0.035689 | -0.011810 | 0.032911 | 21.979 | No |
| rs111869779 | 10 | 125956902 | G/T | -0.165835 | 0.032724 | 0.182307 | 0.066603 | 0.136401 | 0.061285 | -0.004366 | 0.025628 | 0.062984 | 0.052152 | -0.062333 | 0.048648 | 25.681 | No |
| rs80030908 | 13 | 55159898 | A/G | 0.259152 | 0.052739 | -0.302948 | 0.104780 | -0.205756 | 0.097944 | 0.029506 | 0.040668 | -0.104519 | 0.081355 | 0.015066 | 0.076666 | 24.146 | No |
| rs2967270 | 16 | 49178302 | C/T | -0.073733 | 0.015901 | 0.040895 | 0.031513 | 0.081467 | 0.028708 | 0.000788 | 0.012375 | 0.031315 | 0.024894 | -0.032276 | 0.022815 | 21.502 | No |
| rs9956387 | 18 | 44773382 | T/A | 0.066716 | 0.013856 | -0.053019 | 0.027703 | -0.011524 | 0.024976 | -0.003793 | 0.010925 | 0.007171 | 0.022023 | -0.004018 | 0.019964 | 23.184 | No |
| rs58970950 | 20 | 57164391 | C/A | -0.103746 | 0.021418 | 0.107286 | 0.042910 | 0.112190 | 0.039268 | -0.045222 | 0.016822 | 0.072623 | 0.033931 | -0.005187 | 0.031020 | 23.463 | No |

**Table S34:** Age at menarche → Diastolic blood pressure (14 SNPs, 0 at the stricter selection threshold)

| | | | | Exposure | | | | | | Outcome | | | | | | | |
|---|---|---|---|---|---|---|---|---|---|---|---|---|---|---|---|---|---|
| SNP | Chr | Position (bp) | EA/OA | $\hat{\gamma}_o$ | SE | $\hat{\gamma}_f$ | SE | $\hat{\gamma}_m$ | SE | $\hat{\beta}_o$ | SE | $\hat{\beta}_f$ | SE | $\hat{\beta}_m$ | SE | $F$ | Strict |
| rs113385727 | 1 | 72572991 | G/A | 0.132790 | 0.028667 | -0.116167 | 0.055722 | -0.096622 | 0.050523 | 0.002086 | 0.021405 | 0.000753 | 0.043044 | -0.005560 | 0.039740 | 21.457 | No |
| rs5026930 | 2 | 142341359 | G/A | -0.066080 | 0.014301 | 0.065565 | 0.028271 | 0.022760 | 0.025473 | -0.016695 | 0.010766 | 0.008880 | 0.021926 | 0.029201 | 0.019961 | 21.350 | No |
| rs9852717 | 3 | 20710007 | G/T | -0.086781 | 0.016162 | 0.088964 | 0.031765 | 0.066024 | 0.028613 | 0.018188 | 0.012178 | -0.032120 | 0.024454 | 0.009781 | 0.022413 | 28.831 | No |
| rs10053804 | 5 | 135638229 | T/G | 0.066746 | 0.014608 | -0.059314 | 0.028920 | -0.051532 | 0.025935 | 0.002711 | 0.011002 | -0.008474 | 0.022329 | -0.000751 | 0.020314 | 20.877 | No |
| rs851044 | 6 | 35972766 | A/G | 0.064364 | 0.013747 | -0.116116 | 0.027324 | -0.001891 | 0.024652 | -0.005044 | 0.010389 | 0.022882 | 0.021098 | -0.013640 | 0.019285 | 21.921 | No |
| rs314267 | 6 | 105419990 | C/T | -0.079009 | 0.014572 | -0.006674 | 0.029310 | -0.004832 | 0.026575 | 0.006512 | 0.010963 | -0.001140 | 0.022386 | -0.007925 | 0.020530 | 29.398 | No |
| rs73149081 | 7 | 78332992 | T/C | -0.209610 | 0.044056 | 0.165774 | 0.089985 | 0.248588 | 0.084287 | 0.022331 | 0.033199 | -0.063319 | 0.068267 | 0.021100 | 0.062915 | 22.637 | No |
| rs12352703 | 9 | 108917266 | T/G | -0.076675 | 0.014958 | 0.018421 | 0.030098 | 0.007069 | 0.027037 | 0.002574 | 0.011297 | -0.005895 | 0.022866 | -0.001367 | 0.020751 | 26.276 | No |
| rs905884 | 10 | 76995904 | G/T | -0.103529 | 0.022083 | 0.108929 | 0.045026 | 0.069092 | 0.040857 | 0.013009 | 0.016799 | -0.014773 | 0.034766 | -0.004856 | 0.032028 | 21.979 | No |
| rs111869779 | 10 | 125956902 | G/T | -0.165835 | 0.032724 | 0.182307 | 0.066603 | 0.136401 | 0.061285 | 0.022582 | 0.024668 | -0.061598 | 0.050743 | 0.021716 | 0.047582 | 25.681 | No |
| rs80030908 | 13 | 55159898 | A/G | 0.259152 | 0.052739 | -0.302948 | 0.104780 | -0.205756 | 0.097944 | 0.025092 | 0.039435 | -0.010549 | 0.079400 | -0.012230 | 0.074427 | 24.146 | No |
| rs2967270 | 16 | 49178302 | C/T | -0.073733 | 0.015901 | 0.040895 | 0.031513 | 0.081467 | 0.028708 | -0.003878 | 0.011893 | 0.000106 | 0.024286 | 0.014154 | 0.022285 | 21.502 | No |
| rs9956387 | 18 | 44773382 | T/A | 0.066716 | 0.013856 | -0.053019 | 0.027703 | -0.011524 | 0.024976 | -0.004147 | 0.010461 | -0.007471 | 0.021393 | 0.002378 | 0.019476 | 23.184 | No |
| rs58970950 | 20 | 57164391 | C/A | -0.103746 | 0.021418 | 0.107286 | 0.042910 | 0.112190 | 0.039268 | 0.002963 | 0.016254 | -0.024357 | 0.032991 | 0.009671 | 0.030253 | 23.463 | No |

**Table S35:** Age at menarche → Drinks per week (14 SNPs, 0 at the stricter selection threshold)

| | | | | Exposure | | | | | | Outcome | | | | | | | |
|---|---|---|---|---|---|---|---|---|---|---|---|---|---|---|---|---|---|
| SNP | Chr | Position (bp) | EA/OA | $\hat{\gamma}_o$ | SE | $\hat{\gamma}_f$ | SE | $\hat{\gamma}_m$ | SE | $\hat{\beta}_o$ | SE | $\hat{\beta}_f$ | SE | $\hat{\beta}_m$ | SE | $F$ | Strict |
| rs113385727 | 1 | 72572991 | G/A | 0.132790 | 0.028667 | -0.116167 | 0.055722 | -0.096622 | 0.050523 | -0.008049 | 0.037634 | -0.062258 | 0.075550 | 0.085024 | 0.071187 | 21.457 | No |
| rs5026930 | 2 | 142341359 | G/A | -0.066080 | 0.014301 | 0.065565 | 0.028271 | 0.022760 | 0.025473 | 0.022510 | 0.019135 | -0.028241 | 0.038459 | -0.007498 | 0.035187 | 21.350 | No |
| rs9852717 | 3 | 20710007 | G/T | -0.086781 | 0.016162 | 0.088964 | 0.031765 | 0.066024 | 0.028613 | -0.018450 | 0.021534 | 0.041931 | 0.043067 | -0.001914 | 0.039213 | 28.831 | No |
| rs10053804 | 5 | 135638229 | T/G | 0.066746 | 0.014608 | -0.059314 | 0.028920 | -0.051532 | 0.025935 | -0.021105 | 0.019541 | 0.050668 | 0.038539 | -0.003863 | 0.035304 | 20.877 | No |
| rs851044 | 6 | 35972766 | A/G | 0.064364 | 0.013747 | -0.116116 | 0.027324 | -0.001891 | 0.024652 | 0.037246 | 0.018510 | -0.063941 | 0.037225 | -0.008619 | 0.034003 | 21.921 | No |
| rs314267 | 6 | 105419990 | C/T | -0.079009 | 0.014572 | -0.006674 | 0.029310 | -0.004832 | 0.026575 | 0.007717 | 0.019415 | -0.025095 | 0.038762 | 0.012994 | 0.035509 | 29.398 | No |
| rs73149081 | 7 | 78332992 | T/C | -0.209610 | 0.044056 | 0.165774 | 0.089985 | 0.248588 | 0.084287 | 0.049007 | 0.058777 | -0.135874 | 0.116124 | 0.068273 | 0.103508 | 22.637 | No |
| rs12352703 | 9 | 108917266 | T/G | -0.076675 | 0.014958 | 0.018421 | 0.030098 | 0.007069 | 0.027037 | -0.013223 | 0.019786 | 0.061722 | 0.039749 | -0.015871 | 0.036257 | 26.276 | No |
| rs905884 | 10 | 76995904 | G/T | -0.103529 | 0.022083 | 0.108929 | 0.045026 | 0.069092 | 0.040857 | -0.016714 | 0.029830 | 0.006979 | 0.061085 | 0.015604 | 0.054840 | 21.979 | No |
| rs111869779 | 10 | 125956902 | G/T | -0.165835 | 0.032724 | 0.182307 | 0.066603 | 0.136401 | 0.061285 | 0.019002 | 0.043518 | -0.056073 | 0.095105 | -0.001798 | 0.086974 | 25.681 | No |
| rs80030908 | 13 | 55159898 | A/G | 0.259152 | 0.052739 | -0.302948 | 0.104780 | -0.205756 | 0.097944 | -0.057825 | 0.067842 | 0.022064 | 0.134114 | 0.078020 | 0.124404 | 24.146 | No |
| rs2967270 | 16 | 49178302 | C/T | -0.073733 | 0.015901 | 0.040895 | 0.031513 | 0.081467 | 0.028708 | -0.011273 | 0.021185 | 0.022080 | 0.042468 | 0.009926 | 0.039534 | 21.502 | No |
| rs9956387 | 18 | 44773382 | T/A | 0.066716 | 0.013856 | -0.053019 | 0.027703 | -0.011524 | 0.024976 | -0.019866 | 0.018678 | 0.000733 | 0.036978 | 0.037071 | 0.033634 | 23.184 | No |
| rs58970950 | 20 | 57164391 | C/A | -0.103746 | 0.021418 | 0.107286 | 0.042910 | 0.112190 | 0.039268 | -0.012409 | 0.028904 | -0.160194 | 0.057101 | 0.167510 | 0.052772 | 23.463 | No |

**Table S36:** Age at menarche $\rightarrow$ Eczema (14 SNPs, 0 at the stricter selection threshold)

| | | | | Exposure | | | | | | Outcome | | | | | | | |
|---|---|---|---|---|---|---|---|---|---|---|---|---|---|---|---|---|---|
| SNP | Chr | Position (bp) | EA/OA | $\hat{\gamma}_o$ | SE | $\hat{\gamma}_f$ | SE | $\hat{\gamma}_m$ | SE | $\hat{\beta}_o$ | SE | $\hat{\beta}_f$ | SE | $\hat{\beta}_m$ | SE | $F$ | Strict |
| rs113385727 | 1 | 72572991 | G/A | 0.132790 | 0.028667 | -0.116167 | 0.055722 | -0.096622 | 0.050523 | 0.003392 | 0.003965 | -0.004226 | 0.007871 | -0.004791 | 0.007224 | 21.457 | No |
| rs5026930 | 2 | 142341359 | G/A | -0.066080 | 0.014301 | 0.065565 | 0.028271 | 0.022760 | 0.025473 | 0.004209 | 0.002008 | -0.006157 | 0.004025 | -0.001069 | 0.003649 | 21.350 | No |
| rs9852717 | 3 | 20710007 | G/T | -0.086781 | 0.016162 | 0.088964 | 0.031765 | 0.066024 | 0.028613 | 0.002158 | 0.002267 | 0.000836 | 0.004481 | -0.003754 | 0.004090 | 28.831 | No |
| rs10053804 | 5 | 135638229 | T/G | 0.066746 | 0.014608 | -0.059314 | 0.028920 | -0.051532 | 0.025935 | 0.001273 | 0.002051 | -0.004370 | 0.004108 | 0.001263 | 0.003713 | 20.877 | No |
| rs851044 | 6 | 35972766 | A/G | 0.064364 | 0.013747 | -0.116116 | 0.027324 | -0.001891 | 0.024652 | 0.001625 | 0.001940 | 0.000588 | 0.003862 | -0.003042 | 0.003511 | 21.921 | No |
| rs314267 | 6 | 105419990 | C/T | -0.079009 | 0.014572 | -0.006674 | 0.029310 | -0.004832 | 0.026575 | -0.000261 | 0.002044 | -0.001970 | 0.004135 | 0.001137 | 0.003777 | 29.398 | No |
| rs73149081 | 7 | 78332992 | T/C | -0.209610 | 0.044056 | 0.165774 | 0.089985 | 0.248588 | 0.084287 | 0.002398 | 0.006127 | -0.012822 | 0.012466 | 0.009821 | 0.011492 | 22.637 | No |
| rs12352703 | 9 | 108917266 | T/G | -0.076675 | 0.014958 | 0.018421 | 0.030098 | 0.007069 | 0.027037 | -0.003784 | 0.002102 | 0.002135 | 0.004186 | 0.004570 | 0.003785 | 26.276 | No |
| rs905884 | 10 | 76995904 | G/T | -0.103529 | 0.022083 | 0.108929 | 0.045026 | 0.069092 | 0.040857 | -0.001254 | 0.003117 | -0.006886 | 0.006401 | 0.009837 | 0.005876 | 21.979 | No |
| rs111869779 | 10 | 125956902 | G/T | -0.165835 | 0.032724 | 0.182307 | 0.066603 | 0.136401 | 0.061285 | -0.005555 | 0.004563 | 0.001283 | 0.009240 | 0.006852 | 0.008657 | 25.681 | No |
| rs80030908 | 13 | 55159898 | A/G | 0.259152 | 0.052739 | -0.302948 | 0.104780 | -0.205756 | 0.097944 | -0.000604 | 0.007299 | 0.015303 | 0.014645 | -0.012211 | 0.013652 | 24.146 | No |
| rs2967270 | 16 | 49178302 | C/T | -0.073733 | 0.015901 | 0.040895 | 0.031513 | 0.081467 | 0.028708 | 0.000356 | 0.002210 | 0.004087 | 0.004464 | -0.004776 | 0.004091 | 21.502 | No |
| rs9956387 | 18 | 44773382 | T/A | 0.066716 | 0.013856 | -0.053019 | 0.027703 | -0.011524 | 0.024976 | 0.001959 | 0.001954 | 0.000972 | 0.003932 | -0.004862 | 0.003560 | 23.184 | No |
| rs58970950 | 20 | 57164391 | C/A | -0.103746 | 0.021418 | 0.107286 | 0.042910 | 0.112190 | 0.039268 | -0.001917 | 0.003008 | 0.004663 | 0.006042 | -0.000938 | 0.005530 | 23.463 | No |

**Table S37:** Age at menarche $\rightarrow$ Educational attainment (14 SNPs, 0 at the stricter selection threshold)

| | | | | Exposure | | | | | | Outcome | | | | | | | |
|---|---|---|---|---|---|---|---|---|---|---|---|---|---|---|---|---|---|
| SNP | Chr | Position (bp) | EA/OA | $\hat{\gamma}_o$ | SE | $\hat{\gamma}_f$ | SE | $\hat{\gamma}_m$ | SE | $\hat{\beta}_o$ | SE | $\hat{\beta}_f$ | SE | $\hat{\beta}_m$ | SE | $F$ | Strict |
| rs113385727 | 1 | 72572991 | G/A | 0.132790 | 0.028667 | -0.116167 | 0.055722 | -0.096622 | 0.050523 | -0.021996 | 0.019651 | 0.017148 | 0.038923 | 0.034890 | 0.036010 | 21.457 | No |
| rs5026930 | 2 | 142341359 | G/A | -0.066080 | 0.014301 | 0.065565 | 0.028271 | 0.022760 | 0.025473 | -0.005007 | 0.009800 | 0.029262 | 0.019764 | -0.018326 | 0.018050 | 21.350 | No |
| rs9852717 | 3 | 20710007 | G/T | -0.086781 | 0.016162 | 0.088964 | 0.031765 | 0.066024 | 0.028613 | -0.008410 | 0.011119 | 0.022927 | 0.022070 | -0.006600 | 0.020276 | 28.831 | No |
| rs10053804 | 5 | 135638229 | T/G | 0.066746 | 0.014608 | -0.059314 | 0.028920 | -0.051532 | 0.025935 | -0.018525 | 0.010014 | 0.040944 | 0.020119 | 0.001301 | 0.018336 | 20.877 | No |
| rs851044 | 6 | 35972766 | A/G | 0.064364 | 0.013747 | -0.116116 | 0.027324 | -0.001891 | 0.024652 | -0.000870 | 0.009434 | 0.007735 | 0.019002 | 0.001978 | 0.017433 | 21.921 | No |
| rs314267 | 6 | 105419990 | C/T | -0.079009 | 0.014572 | -0.006674 | 0.029310 | -0.004832 | 0.026575 | 0.004609 | 0.009996 | 0.011609 | 0.020163 | -0.034501 | 0.018561 | 29.398 | No |
| rs73149081 | 7 | 78332992 | T/C | -0.209610 | 0.044056 | 0.165774 | 0.089985 | 0.248588 | 0.084287 | 0.058296 | 0.030462 | -0.118492 | 0.061716 | -0.007766 | 0.057107 | 22.637 | No |
| rs12352703 | 9 | 108917266 | T/G | -0.076675 | 0.014958 | 0.018421 | 0.030098 | 0.007069 | 0.027037 | -0.003446 | 0.010306 | 0.006843 | 0.020643 | -0.007784 | 0.018777 | 26.276 | No |
| rs905884 | 10 | 76995904 | G/T | -0.103529 | 0.022083 | 0.108929 | 0.045026 | 0.069092 | 0.040857 | 0.039729 | 0.015408 | -0.019469 | 0.031364 | -0.057004 | 0.029013 | 21.979 | No |
| rs111869779 | 10 | 125956902 | G/T | -0.165835 | 0.032724 | 0.182307 | 0.066603 | 0.136401 | 0.061285 | -0.038183 | 0.022693 | 0.094620 | 0.045990 | -0.015956 | 0.043316 | 25.681 | No |
| rs80030908 | 13 | 55159898 | A/G | 0.259152 | 0.052739 | -0.302948 | 0.104780 | -0.205756 | 0.097944 | -0.035704 | 0.036232 | -0.087925 | 0.072064 | 0.159521 | 0.067745 | 24.146 | No |
| rs2967270 | 16 | 49178302 | C/T | -0.073733 | 0.015901 | 0.040895 | 0.031513 | 0.081467 | 0.028708 | 0.006617 | 0.010868 | -0.015958 | 0.021915 | 0.005600 | 0.020155 | 21.502 | No |
| rs9956387 | 18 | 44773382 | T/A | 0.066716 | 0.013856 | -0.053019 | 0.027703 | -0.011524 | 0.024976 | 0.003828 | 0.009506 | 0.007266 | 0.019263 | 0.007699 | 0.017606 | 23.184 | No |
| rs58970950 | 20 | 57164391 | C/A | -0.103746 | 0.021418 | 0.107286 | 0.042910 | 0.112190 | 0.039268 | -0.016148 | 0.014944 | 0.002132 | 0.029884 | 0.010073 | 0.027475 | 23.463 | No |

**Table S38:** Age at menarche → Ever smoked (14 SNPs, 0 at the stricter selection threshold)

| | | | | Exposure | | | | | | Outcome | | | | | | | |
|---|---|---|---|---|---|---|---|---|---|---|---|---|---|---|---|---|---|
| SNP | Chr | Position (bp) | EA/OA | $\hat{\gamma}_o$ | SE | $\hat{\gamma}_f$ | SE | $\hat{\gamma}_m$ | SE | $\hat{\beta}_o$ | SE | $\hat{\beta}_f$ | SE | $\hat{\beta}_m$ | SE | $F$ | Strict |
| rs113385727 | 1 | 72572991 | G/A | 0.132790 | 0.028667 | -0.116167 | 0.055722 | -0.096622 | 0.050523 | 0.010019 | 0.010523 | -0.009983 | 0.021162 | -0.010176 | 0.019507 | 21.457 | No |
| rs5026930 | 2 | 142341359 | G/A | -0.066080 | 0.014301 | 0.065565 | 0.028271 | 0.022760 | 0.025473 | 0.001935 | 0.005303 | -0.014717 | 0.010787 | 0.011425 | 0.009805 | 21.350 | No |
| rs9852717 | 3 | 20710007 | G/T | -0.086781 | 0.016162 | 0.088964 | 0.031765 | 0.066024 | 0.028613 | 0.004395 | 0.005995 | 0.003351 | 0.012027 | -0.010474 | 0.011022 | 28.831 | No |
| rs10053804 | 5 | 135638229 | T/G | 0.066746 | 0.014608 | -0.059314 | 0.028920 | -0.051532 | 0.025935 | -0.009931 | 0.005410 | 0.013108 | 0.010992 | 0.005744 | 0.009990 | 20.877 | No |
| rs851044 | 6 | 35972766 | A/G | 0.064364 | 0.013747 | -0.116116 | 0.027324 | -0.001891 | 0.024652 | -0.001079 | 0.005113 | -0.005379 | 0.010364 | 0.005505 | 0.009468 | 21.921 | No |
| rs314267 | 6 | 105419990 | C/T | -0.079009 | 0.014572 | -0.006674 | 0.029310 | -0.004832 | 0.026575 | -0.004325 | 0.005399 | -0.010499 | 0.010985 | 0.021189 | 0.010070 | 29.398 | No |
| rs73149081 | 7 | 78332992 | T/C | -0.209610 | 0.044056 | 0.165774 | 0.089985 | 0.248588 | 0.084287 | -0.028067 | 0.016326 | 0.024410 | 0.033585 | 0.043879 | 0.030878 | 22.637 | No |
| rs12352703 | 9 | 108917266 | T/G | -0.076675 | 0.014958 | 0.018421 | 0.030098 | 0.007069 | 0.027037 | 0.014824 | 0.005560 | -0.013053 | 0.011230 | -0.011362 | 0.010181 | 26.276 | No |
| rs905884 | 10 | 76995904 | G/T | -0.103529 | 0.022083 | 0.108929 | 0.045026 | 0.069092 | 0.040857 | -0.003845 | 0.008275 | -0.007980 | 0.017127 | 0.013414 | 0.015775 | 21.979 | No |
| rs111869779 | 10 | 125956902 | G/T | -0.165835 | 0.032724 | 0.182307 | 0.066603 | 0.136401 | 0.061285 | -0.006889 | 0.012179 | 0.027499 | 0.025011 | -0.013502 | 0.023414 | 25.681 | No |
| rs80030908 | 13 | 55159898 | A/G | 0.259152 | 0.052739 | -0.302948 | 0.104780 | -0.205756 | 0.097944 | 0.003249 | 0.019457 | -0.020958 | 0.039147 | 0.016697 | 0.036704 | 24.146 | No |
| rs2967270 | 16 | 49178302 | C/T | -0.073733 | 0.015901 | 0.040895 | 0.031513 | 0.081467 | 0.028708 | 0.002120 | 0.005856 | -0.004932 | 0.011949 | 0.005385 | 0.010963 | 21.502 | No |
| rs9956387 | 18 | 44773382 | T/A | 0.066716 | 0.013856 | -0.053019 | 0.027703 | -0.011524 | 0.024976 | 0.000071 | 0.005154 | 0.002403 | 0.010517 | 0.001771 | 0.009563 | 23.184 | No |
| rs58970950 | 20 | 57164391 | C/A | -0.103746 | 0.021418 | 0.107286 | 0.042910 | 0.112190 | 0.039268 | 0.002106 | 0.007990 | -0.020582 | 0.016252 | 0.018424 | 0.014908 | 23.463 | No |

**Table S39:** Age at menarche → Ever used cannabis (14 SNPs, 0 at the stricter selection threshold)

| | | | | Exposure | | | | | | Outcome | | | | | | | |
|---|---|---|---|---|---|---|---|---|---|---|---|---|---|---|---|---|---|
| SNP | Chr | Position (bp) | EA/OA | $\hat{\gamma}_o$ | SE | $\hat{\gamma}_f$ | SE | $\hat{\gamma}_m$ | SE | $\hat{\beta}_o$ | SE | $\hat{\beta}_f$ | SE | $\hat{\beta}_m$ | SE | $F$ | Strict |
| rs113385727 | 1 | 72572991 | G/A | 0.132790 | 0.028667 | -0.116167 | 0.055722 | -0.096622 | 0.050523 | 0.015422 | 0.014665 | -0.071060 | 0.029545 | 0.035247 | 0.027848 | 21.457 | No |
| rs5026930 | 2 | 142341359 | G/A | -0.066080 | 0.014301 | 0.065565 | 0.028271 | 0.022760 | 0.025473 | 0.009796 | 0.007459 | -0.027527 | 0.015073 | 0.009535 | 0.013795 | 21.350 | No |
| rs9852717 | 3 | 20710007 | G/T | -0.086781 | 0.016162 | 0.088964 | 0.031765 | 0.066024 | 0.028613 | 0.006143 | 0.008395 | -0.026050 | 0.016856 | 0.015258 | 0.015357 | 28.831 | No |
| rs10053804 | 5 | 135638229 | T/G | 0.066746 | 0.014608 | -0.059314 | 0.028920 | -0.051532 | 0.025935 | -0.010454 | 0.007618 | 0.014871 | 0.015089 | 0.005259 | 0.013823 | 20.877 | No |
| rs851044 | 6 | 35972766 | A/G | 0.064364 | 0.013747 | -0.116116 | 0.027324 | -0.001891 | 0.024652 | -0.005077 | 0.007215 | -0.005848 | 0.014584 | 0.016705 | 0.013329 | 21.921 | No |
| rs314267 | 6 | 105419990 | C/T | -0.079009 | 0.014572 | -0.006674 | 0.029310 | -0.004832 | 0.026575 | -0.003398 | 0.007571 | -0.004894 | 0.015187 | 0.008020 | 0.013932 | 29.398 | No |
| rs73149081 | 7 | 78332992 | T/C | -0.209610 | 0.044056 | 0.165774 | 0.089985 | 0.248588 | 0.084287 | -0.011105 | 0.022929 | -0.114448 | 0.045415 | 0.139751 | 0.040507 | 22.637 | No |
| rs12352703 | 9 | 108917266 | T/G | -0.076675 | 0.014958 | 0.018421 | 0.030098 | 0.007069 | 0.027037 | -0.012136 | 0.007714 | 0.023916 | 0.015555 | -0.002013 | 0.014195 | 26.276 | No |
| rs905884 | 10 | 76995904 | G/T | -0.103529 | 0.022083 | 0.108929 | 0.045026 | 0.069092 | 0.040857 | -0.001085 | 0.011626 | -0.007984 | 0.023888 | 0.014607 | 0.021460 | 21.979 | No |
| rs111869779 | 10 | 125956902 | G/T | -0.165835 | 0.032724 | 0.182307 | 0.066603 | 0.136401 | 0.061285 | 0.030735 | 0.016986 | 0.013467 | 0.037317 | -0.066887 | 0.034141 | 25.681 | No |
| rs80030908 | 13 | 55159898 | A/G | 0.259152 | 0.052739 | -0.302948 | 0.104780 | -0.205756 | 0.097944 | -0.033467 | 0.026419 | 0.025418 | 0.052697 | 0.049655 | 0.048895 | 24.146 | No |
| rs2967270 | 16 | 49178302 | C/T | -0.073733 | 0.015901 | 0.040895 | 0.031513 | 0.081467 | 0.028708 | -0.009236 | 0.008261 | 0.021120 | 0.016631 | -0.004452 | 0.015485 | 21.502 | No |
| rs9956387 | 18 | 44773382 | T/A | 0.066716 | 0.013856 | -0.053019 | 0.027703 | -0.011524 | 0.024976 | 0.006826 | 0.007280 | -0.003227 | 0.014467 | -0.005845 | 0.013173 | 23.184 | No |
| rs58970950 | 20 | 57164391 | C/A | -0.103746 | 0.021418 | 0.107286 | 0.042910 | 0.112190 | 0.039268 | -0.004180 | 0.011274 | 0.008850 | 0.022393 | -0.008813 | 0.020700 | 23.463 | No |

**Table S40:** Age at menarche $\rightarrow$ $FEV_1$ (14 SNPs, 0 at the stricter selection threshold)

| | | | | Exposure | | | | | | Outcome | | | | | | | |
|---|---|---|---|---|---|---|---|---|---|---|---|---|---|---|---|---|---|
| SNP | Chr | Position (bp) | EA/OA | $\hat{\gamma}_o$ | SE | $\hat{\gamma}_f$ | SE | $\hat{\gamma}_m$ | SE | $\hat{\beta}_o$ | SE | $\hat{\beta}_f$ | SE | $\hat{\beta}_m$ | SE | $F$ | Strict |
| rs113385727 | 1 | 72572991 | G/A | 0.132790 | 0.028667 | -0.116167 | 0.055722 | -0.096622 | 0.050523 | -0.034271 | 0.019826 | 0.017708 | 0.039479 | 0.050406 | 0.036480 | 21.457 | No |
| rs5026930 | 2 | 142341359 | G/A | -0.066080 | 0.014301 | 0.065565 | 0.028271 | 0.022760 | 0.025473 | -0.011107 | 0.010029 | 0.038235 | 0.020220 | -0.022729 | 0.018345 | 21.350 | No |
| rs9852717 | 3 | 20710007 | G/T | -0.086781 | 0.016162 | 0.088964 | 0.031765 | 0.066024 | 0.028613 | 0.004799 | 0.011352 | 0.022310 | 0.022500 | -0.033367 | 0.020549 | 28.831 | No |
| rs10053804 | 5 | 135638229 | T/G | 0.066746 | 0.014608 | -0.059314 | 0.028920 | -0.051532 | 0.025935 | 0.013385 | 0.010224 | -0.008379 | 0.020546 | -0.010227 | 0.018641 | 20.877 | No |
| rs851044 | 6 | 35972766 | A/G | 0.064364 | 0.013747 | -0.116116 | 0.027324 | -0.001891 | 0.024652 | 0.018020 | 0.009671 | -0.022725 | 0.019403 | -0.009435 | 0.017697 | 21.921 | No |
| rs314267 | 6 | 105419990 | C/T | -0.079009 | 0.014572 | -0.006674 | 0.029310 | -0.004832 | 0.026575 | 0.011303 | 0.010214 | 0.019370 | 0.020571 | -0.025512 | 0.018865 | 29.398 | No |
| rs73149081 | 7 | 78332992 | T/C | -0.209610 | 0.044056 | 0.165774 | 0.089985 | 0.248588 | 0.084287 | -0.019037 | 0.031053 | 0.022768 | 0.063899 | 0.013850 | 0.058532 | 22.637 | No |
| rs12352703 | 9 | 108917266 | T/G | -0.076675 | 0.014958 | 0.018421 | 0.030098 | 0.007069 | 0.027037 | -0.029313 | 0.010489 | 0.020901 | 0.021014 | 0.017484 | 0.019036 | 26.276 | No |
| rs905884 | 10 | 76995904 | G/T | -0.103529 | 0.022083 | 0.108929 | 0.045026 | 0.069092 | 0.040857 | 0.004029 | 0.015575 | -0.008402 | 0.031846 | -0.011577 | 0.029422 | 21.979 | No |
| rs111869779 | 10 | 125956902 | G/T | -0.165835 | 0.032724 | 0.182307 | 0.066603 | 0.136401 | 0.061285 | 0.006927 | 0.022971 | 0.020225 | 0.046499 | -0.033022 | 0.043293 | 25.681 | No |
| rs80030908 | 13 | 55159898 | A/G | 0.259152 | 0.052739 | -0.302948 | 0.104780 | -0.205756 | 0.097944 | -0.056893 | 0.036739 | 0.048200 | 0.072686 | 0.063921 | 0.068022 | 24.146 | No |
| rs2967270 | 16 | 49178302 | C/T | -0.073733 | 0.015901 | 0.040895 | 0.031513 | 0.081467 | 0.028708 | -0.004934 | 0.011102 | 0.013039 | 0.022363 | 0.003625 | 0.020480 | 21.502 | No |
| rs9956387 | 18 | 44773382 | T/A | 0.066716 | 0.013856 | -0.053019 | 0.027703 | -0.011524 | 0.024976 | 0.003750 | 0.009754 | 0.009174 | 0.019699 | -0.013788 | 0.017896 | 23.184 | No |
| rs58970950 | 20 | 57164391 | C/A | -0.103746 | 0.021418 | 0.107286 | 0.042910 | 0.112190 | 0.039268 | -0.009572 | 0.015099 | 0.013069 | 0.030334 | 0.015262 | 0.027849 | 23.463 | No |

**Table S41:** Age at menarche $\rightarrow$ Hay fever (14 SNPs, 0 at the stricter selection threshold)

| | | | | Exposure | | | | | | Outcome | | | | | | | |
|---|---|---|---|---|---|---|---|---|---|---|---|---|---|---|---|---|---|
| SNP | Chr | Position (bp) | EA/OA | $\hat{\gamma}_o$ | SE | $\hat{\gamma}_f$ | SE | $\hat{\gamma}_m$ | SE | $\hat{\beta}_o$ | SE | $\hat{\beta}_f$ | SE | $\hat{\beta}_m$ | SE | $F$ | Strict |
| rs113385727 | 1 | 72572991 | G/A | 0.132790 | 0.028667 | -0.116167 | 0.055722 | -0.096622 | 0.050523 | 0.005199 | 0.008560 | -0.000969 | 0.017406 | -0.012818 | 0.016051 | 21.457 | No |
| rs5026930 | 2 | 142341359 | G/A | -0.066080 | 0.014301 | 0.065565 | 0.028271 | 0.022760 | 0.025473 | -0.004262 | 0.004366 | 0.006017 | 0.008900 | 0.005455 | 0.008124 | 21.350 | No |
| rs9852717 | 3 | 20710007 | G/T | -0.086781 | 0.016162 | 0.088964 | 0.031765 | 0.066024 | 0.028613 | 0.007522 | 0.004937 | -0.028650 | 0.010033 | 0.016485 | 0.009238 | 28.831 | No |
| rs10053804 | 5 | 135638229 | T/G | 0.066746 | 0.014608 | -0.059314 | 0.028920 | -0.051532 | 0.025935 | 0.005341 | 0.004454 | -0.016471 | 0.009120 | 0.005995 | 0.008292 | 20.877 | No |
| rs851044 | 6 | 35972766 | A/G | 0.064364 | 0.013747 | -0.116116 | 0.027324 | -0.001891 | 0.024652 | 0.000173 | 0.004214 | -0.008641 | 0.008621 | 0.008469 | 0.007899 | 21.921 | No |
| rs314267 | 6 | 105419990 | C/T | -0.079009 | 0.014572 | -0.006674 | 0.029310 | -0.004832 | 0.026575 | 0.002151 | 0.004440 | 0.005047 | 0.009180 | -0.006362 | 0.008429 | 29.398 | No |
| rs73149081 | 7 | 78332992 | T/C | -0.209610 | 0.044056 | 0.165774 | 0.089985 | 0.248588 | 0.084287 | -0.009507 | 0.013267 | -0.042607 | 0.027577 | 0.054787 | 0.025607 | 22.637 | No |
| rs12352703 | 9 | 108917266 | T/G | -0.076675 | 0.014958 | 0.018421 | 0.030098 | 0.007069 | 0.027037 | -0.002247 | 0.004575 | 0.011022 | 0.009333 | -0.004383 | 0.008490 | 26.276 | No |
| rs905884 | 10 | 76995904 | G/T | -0.103529 | 0.022083 | 0.108929 | 0.045026 | 0.069092 | 0.040857 | 0.011543 | 0.006818 | -0.018267 | 0.014235 | -0.003943 | 0.013143 | 21.979 | No |
| rs111869779 | 10 | 125956902 | G/T | -0.165835 | 0.032724 | 0.182307 | 0.066603 | 0.136401 | 0.061285 | 0.001586 | 0.010002 | 0.022180 | 0.020775 | -0.027623 | 0.019562 | 25.681 | No |
| rs80030908 | 13 | 55159898 | A/G | 0.259152 | 0.052739 | -0.302948 | 0.104780 | -0.205756 | 0.097944 | -0.026722 | 0.016004 | 0.060436 | 0.032332 | -0.002392 | 0.030420 | 24.146 | No |
| rs2967270 | 16 | 49178302 | C/T | -0.073733 | 0.015901 | 0.040895 | 0.031513 | 0.081467 | 0.028708 | 0.003320 | 0.004816 | -0.009628 | 0.009938 | -0.006141 | 0.009157 | 21.502 | No |
| rs9956387 | 18 | 44773382 | T/A | 0.066716 | 0.013856 | -0.053019 | 0.027703 | -0.011524 | 0.024976 | 0.004656 | 0.004252 | 0.001430 | 0.008678 | -0.004695 | 0.007900 | 23.184 | No |
| rs58970950 | 20 | 57164391 | C/A | -0.103746 | 0.021418 | 0.107286 | 0.042910 | 0.112190 | 0.039268 | 0.007572 | 0.006530 | -0.025089 | 0.013378 | 0.011137 | 0.012367 | 23.463 | No |

**Table S42:** Age at menarche $\rightarrow$ HDL cholesterol (14 SNPs, 0 at the stricter selection threshold)

| | | | | Exposure | | | | | | Outcome | | | | | | | |
|---|---|---|---|---|---|---|---|---|---|---|---|---|---|---|---|---|---|
| SNP | Chr | Position (bp) | EA/OA | $\hat{\gamma}_o$ | SE | $\hat{\gamma}_f$ | SE | $\hat{\gamma}_m$ | SE | $\hat{\beta}_o$ | SE | $\hat{\beta}_f$ | SE | $\hat{\beta}_m$ | SE | $F$ | Strict |
| rs113385727 | 1 | 72572991 | G/A | 0.132790 | 0.028667 | -0.116167 | 0.055722 | -0.096622 | 0.050523 | -0.007180 | 0.022489 | -0.006697 | 0.045247 | 0.040660 | 0.042511 | 21.457 | No |
| rs5026930 | 2 | 142341359 | G/A | -0.066080 | 0.014301 | 0.065565 | 0.028271 | 0.022760 | 0.025473 | -0.005082 | 0.011262 | 0.021755 | 0.023027 | -0.014910 | 0.020947 | 21.350 | No |
| rs9852717 | 3 | 20710007 | G/T | -0.086781 | 0.016162 | 0.088964 | 0.031765 | 0.066024 | 0.028613 | 0.017937 | 0.012773 | 0.005859 | 0.025756 | -0.037032 | 0.023571 | 28.831 | No |
| rs10053804 | 5 | 135638229 | T/G | 0.066746 | 0.014608 | -0.059314 | 0.028920 | -0.051532 | 0.025935 | -0.006625 | 0.011512 | 0.003807 | 0.023297 | 0.002728 | 0.021219 | 20.877 | No |
| rs851044 | 6 | 35972766 | A/G | 0.064364 | 0.013747 | -0.116116 | 0.027324 | -0.001891 | 0.024652 | -0.003239 | 0.010908 | -0.001932 | 0.022012 | 0.024922 | 0.020177 | 21.921 | No |
| rs314267 | 6 | 105419990 | C/T | -0.079009 | 0.014572 | -0.006674 | 0.029310 | -0.004832 | 0.026575 | 0.012731 | 0.011482 | 0.025749 | 0.023331 | -0.045220 | 0.021485 | 29.398 | No |
| rs73149081 | 7 | 78332992 | T/C | -0.209610 | 0.044056 | 0.165774 | 0.089985 | 0.248588 | 0.084287 | 0.036838 | 0.034652 | -0.113546 | 0.071237 | 0.039913 | 0.065842 | 22.637 | No |
| rs12352703 | 9 | 108917266 | T/G | -0.076675 | 0.014958 | 0.018421 | 0.030098 | 0.007069 | 0.027037 | -0.016671 | 0.011848 | 0.019894 | 0.023984 | -0.001857 | 0.021848 | 26.276 | No |
| rs905884 | 10 | 76995904 | G/T | -0.103529 | 0.022083 | 0.108929 | 0.045026 | 0.069092 | 0.040857 | -0.006967 | 0.017644 | -0.037619 | 0.036548 | 0.033135 | 0.033881 | 21.979 | No |
| rs111869779 | 10 | 125956902 | G/T | -0.165835 | 0.032724 | 0.182307 | 0.066603 | 0.136401 | 0.061285 | 0.015499 | 0.025895 | 0.028202 | 0.053240 | -0.075990 | 0.050143 | 25.681 | No |
| rs80030908 | 13 | 55159898 | A/G | 0.259152 | 0.052739 | -0.302948 | 0.104780 | -0.205756 | 0.097944 | 0.020532 | 0.041150 | 0.033696 | 0.083096 | -0.064975 | 0.077862 | 24.146 | No |
| rs2967270 | 16 | 49178302 | C/T | -0.073733 | 0.015901 | 0.040895 | 0.031513 | 0.081467 | 0.028708 | -0.007623 | 0.012497 | 0.029960 | 0.025355 | -0.014945 | 0.023253 | 21.502 | No |
| rs9956387 | 18 | 44773382 | T/A | 0.066716 | 0.013856 | -0.053019 | 0.027703 | -0.011524 | 0.024976 | 0.000981 | 0.010969 | 0.021522 | 0.022274 | -0.008260 | 0.020271 | 23.184 | No |
| rs58970950 | 20 | 57164391 | C/A | -0.103746 | 0.021418 | 0.107286 | 0.042910 | 0.112190 | 0.039268 | -0.006793 | 0.017093 | 0.039521 | 0.034506 | -0.024833 | 0.031661 | 23.463 | No |

**Table S43:** Age at menarche $\rightarrow$ Height (14 SNPs, 0 at the stricter selection threshold)

| | | | | Exposure | | | | | | Outcome | | | | | | | |
|---|---|---|---|---|---|---|---|---|---|---|---|---|---|---|---|---|---|
| SNP | Chr | Position (bp) | EA/OA | $\hat{\gamma}_o$ | SE | $\hat{\gamma}_f$ | SE | $\hat{\gamma}_m$ | SE | $\hat{\beta}_o$ | SE | $\hat{\beta}_f$ | SE | $\hat{\beta}_m$ | SE | $F$ | Strict |
| rs113385727 | 1 | 72572991 | G/A | 0.132790 | 0.028667 | -0.116167 | 0.055722 | -0.096622 | 0.050523 | 0.009429 | 0.017733 | 0.006276 | 0.034736 | -0.020196 | 0.032228 | 21.457 | No |
| rs5026930 | 2 | 142341359 | G/A | -0.066080 | 0.014301 | 0.065565 | 0.028271 | 0.022760 | 0.025473 | 0.017305 | 0.008824 | -0.023237 | 0.017620 | -0.012161 | 0.016154 | 21.350 | No |
| rs9852717 | 3 | 20710007 | G/T | -0.086781 | 0.016162 | 0.088964 | 0.031765 | 0.066024 | 0.028613 | -0.015556 | 0.010012 | 0.006883 | 0.019644 | 0.015171 | 0.018125 | 28.831 | No |
| rs10053804 | 5 | 135638229 | T/G | 0.066746 | 0.014608 | -0.059314 | 0.028920 | -0.051532 | 0.025935 | -0.009938 | 0.009010 | 0.024238 | 0.017970 | 0.000612 | 0.016441 | 20.877 | No |
| rs851044 | 6 | 35972766 | A/G | 0.064364 | 0.013747 | -0.116116 | 0.027324 | -0.001891 | 0.024652 | -0.007370 | 0.008474 | -0.004460 | 0.016966 | -0.003435 | 0.015617 | 21.921 | No |
| rs314267 | 6 | 105419990 | C/T | -0.079009 | 0.014572 | -0.006674 | 0.029310 | -0.004832 | 0.026575 | -0.035319 | 0.009003 | -0.028252 | 0.017992 | 0.000485 | 0.016633 | 29.398 | No |
| rs73149081 | 7 | 78332992 | T/C | -0.209610 | 0.044056 | 0.165774 | 0.089985 | 0.248588 | 0.084287 | -0.024483 | 0.027542 | -0.030494 | 0.055521 | 0.060976 | 0.051308 | 22.637 | No |
| rs12352703 | 9 | 108917266 | T/G | -0.076675 | 0.014958 | 0.018421 | 0.030098 | 0.007069 | 0.027037 | -0.030271 | 0.009269 | 0.015910 | 0.018414 | -0.005662 | 0.016803 | 26.276 | No |
| rs905884 | 10 | 76995904 | G/T | -0.103529 | 0.022083 | 0.108929 | 0.045026 | 0.069092 | 0.040857 | -0.013992 | 0.013915 | 0.009521 | 0.028022 | -0.015255 | 0.026006 | 21.979 | No |
| rs111869779 | 10 | 125956902 | G/T | -0.165835 | 0.032724 | 0.182307 | 0.066603 | 0.136401 | 0.061285 | -0.009870 | 0.020593 | 0.076872 | 0.041227 | -0.029523 | 0.038962 | 25.681 | No |
| rs80030908 | 13 | 55159898 | A/G | 0.259152 | 0.052739 | -0.302948 | 0.104780 | -0.205756 | 0.097944 | 0.026265 | 0.032973 | -0.024588 | 0.064918 | -0.029304 | 0.061228 | 24.146 | No |
| rs2967270 | 16 | 49178302 | C/T | -0.073733 | 0.015901 | 0.040895 | 0.031513 | 0.081467 | 0.028708 | 0.001644 | 0.009805 | 0.004215 | 0.019625 | -0.010195 | 0.018084 | 21.502 | No |
| rs9956387 | 18 | 44773382 | T/A | 0.066716 | 0.013856 | -0.053019 | 0.027703 | -0.011524 | 0.024976 | 0.015563 | 0.008541 | -0.012003 | 0.017176 | 0.011837 | 0.015773 | 23.184 | No |
| rs58970950 | 20 | 57164391 | C/A | -0.103746 | 0.021418 | 0.107286 | 0.042910 | 0.112190 | 0.039268 | 0.009944 | 0.013511 | -0.034206 | 0.026737 | 0.012506 | 0.024628 | 23.463 | No |

**Table S44:** Age at menarche $\rightarrow$ Hourly income (14 SNPs, 0 at the stricter selection threshold)

| | | | | Exposure | | | | | | Outcome | | | | | | | |
|---|---|---|---|---|---|---|---|---|---|---|---|---|---|---|---|---|---|
| SNP | Chr | Position (bp) | EA/OA | $\hat{\gamma}_o$ | SE | $\hat{\gamma}_f$ | SE | $\hat{\gamma}_m$ | SE | $\hat{\beta}_o$ | SE | $\hat{\beta}_f$ | SE | $\hat{\beta}_m$ | SE | $F$ | Strict |
| rs113385727 | 1 | 72572991 | G/A | 0.132790 | 0.028667 | -0.116167 | 0.055722 | -0.096622 | 0.050523 | -0.015808 | 0.025432 | 0.081974 | 0.046976 | -0.047261 | 0.042810 | 21.457 | No |
| rs5026930 | 2 | 142341359 | G/A | -0.066080 | 0.014301 | 0.065565 | 0.028271 | 0.022760 | 0.025473 | 0.001786 | 0.012987 | 0.001041 | 0.024151 | -0.004630 | 0.021594 | 21.350 | No |
| rs9852717 | 3 | 20710007 | G/T | -0.086781 | 0.016162 | 0.088964 | 0.031765 | 0.066024 | 0.028613 | -0.004583 | 0.014694 | 0.053863 | 0.026873 | -0.049597 | 0.024277 | 28.831 | No |
| rs10053804 | 5 | 135638229 | T/G | 0.066746 | 0.014608 | -0.059314 | 0.028920 | -0.051532 | 0.025935 | -0.010020 | 0.013250 | 0.026245 | 0.024516 | -0.001352 | 0.021915 | 20.877 | No |
| rs851044 | 6 | 35972766 | A/G | 0.064364 | 0.013747 | -0.116116 | 0.027324 | -0.001891 | 0.024652 | -0.004969 | 0.012529 | 0.028575 | 0.023241 | -0.021427 | 0.020907 | 21.921 | No |
| rs314267 | 6 | 105419990 | C/T | -0.079009 | 0.014572 | -0.006674 | 0.029310 | -0.004832 | 0.026575 | -0.017897 | 0.013242 | 0.039178 | 0.024585 | -0.010613 | 0.022194 | 29.398 | No |
| rs73149081 | 7 | 78332992 | T/C | -0.209610 | 0.044056 | 0.165774 | 0.089985 | 0.248588 | 0.084287 | -0.034210 | 0.039386 | -0.034104 | 0.074415 | 0.075989 | 0.067551 | 22.637 | No |
| rs12352703 | 9 | 108917266 | T/G | -0.076675 | 0.014958 | 0.018421 | 0.030098 | 0.007069 | 0.027037 | -0.016827 | 0.013582 | -0.004809 | 0.025113 | 0.020819 | 0.022394 | 26.276 | No |
| rs905884 | 10 | 76995904 | G/T | -0.103529 | 0.022083 | 0.108929 | 0.045026 | 0.069092 | 0.040857 | 0.054063 | 0.020248 | -0.066379 | 0.038206 | -0.033031 | 0.034873 | 21.979 | No |
| rs111869779 | 10 | 125956902 | G/T | -0.165835 | 0.032724 | 0.182307 | 0.066603 | 0.136401 | 0.061285 | 0.002422 | 0.029384 | 0.073354 | 0.055910 | -0.086454 | 0.051742 | 25.681 | No |
| rs80030908 | 13 | 55159898 | A/G | 0.259152 | 0.052739 | -0.302948 | 0.104780 | -0.205756 | 0.097944 | -0.041208 | 0.045854 | 0.058315 | 0.085477 | 0.033713 | 0.078959 | 24.146 | No |
| rs2967270 | 16 | 49178302 | C/T | -0.073733 | 0.015901 | 0.040895 | 0.031513 | 0.081467 | 0.028708 | -0.008314 | 0.014421 | 0.034347 | 0.026722 | -0.017339 | 0.024142 | 21.502 | No |
| rs9956387 | 18 | 44773382 | T/A | 0.066716 | 0.013856 | -0.053019 | 0.027703 | -0.011524 | 0.024976 | -0.000530 | 0.012643 | -0.006322 | 0.023491 | 0.016162 | 0.020941 | 23.184 | No |
| rs58970950 | 20 | 57164391 | C/A | -0.103746 | 0.021418 | 0.107286 | 0.042910 | 0.112190 | 0.039268 | -0.009640 | 0.019572 | -0.027591 | 0.036195 | 0.039186 | 0.032618 | 23.463 | No |

**Table S45:** Age at menarche $\rightarrow$ Household income (14 SNPs, 0 at the stricter selection threshold)

| | | | | Exposure | | | | | | Outcome | | | | | | | |
|---|---|---|---|---|---|---|---|---|---|---|---|---|---|---|---|---|---|
| SNP | Chr | Position (bp) | EA/OA | $\hat{\gamma}_o$ | SE | $\hat{\gamma}_f$ | SE | $\hat{\gamma}_m$ | SE | $\hat{\beta}_o$ | SE | $\hat{\beta}_f$ | SE | $\hat{\beta}_m$ | SE | $F$ | Strict |
| rs113385727 | 1 | 72572991 | G/A | 0.132790 | 0.028667 | -0.116167 | 0.055722 | -0.096622 | 0.050523 | -0.030050 | 0.020907 | 0.011317 | 0.041117 | 0.052811 | 0.037770 | 21.457 | No |
| rs5026930 | 2 | 142341359 | G/A | -0.066080 | 0.014301 | 0.065565 | 0.028271 | 0.022760 | 0.025473 | -0.018824 | 0.010567 | 0.046750 | 0.020914 | -0.014269 | 0.018944 | 21.350 | No |
| rs9852717 | 3 | 20710007 | G/T | -0.086781 | 0.016162 | 0.088964 | 0.031765 | 0.066024 | 0.028613 | -0.004572 | 0.011977 | 0.024581 | 0.023431 | -0.014760 | 0.021388 | 28.831 | No |
| rs10053804 | 5 | 135638229 | T/G | 0.066746 | 0.014608 | -0.059314 | 0.028920 | -0.051532 | 0.025935 | -0.010402 | 0.010784 | -0.014022 | 0.021330 | 0.040438 | 0.019339 | 20.877 | No |
| rs851044 | 6 | 35972766 | A/G | 0.064364 | 0.013747 | -0.116116 | 0.027324 | -0.001891 | 0.024652 | -0.005021 | 0.010184 | 0.020078 | 0.020213 | -0.009504 | 0.018432 | 21.921 | No |
| rs314267 | 6 | 105419990 | C/T | -0.079009 | 0.014572 | -0.006674 | 0.029310 | -0.004832 | 0.026575 | 0.003652 | 0.010760 | 0.030822 | 0.021361 | -0.045519 | 0.019553 | 29.398 | No |
| rs73149081 | 7 | 78332992 | T/C | -0.209610 | 0.044056 | 0.165774 | 0.089985 | 0.248588 | 0.084287 | -0.041038 | 0.032458 | -0.043591 | 0.064989 | 0.120489 | 0.059838 | 22.637 | No |
| rs12352703 | 9 | 108917266 | T/G | -0.076675 | 0.014958 | 0.018421 | 0.030098 | 0.007069 | 0.027037 | -0.010617 | 0.011033 | -0.009846 | 0.021933 | 0.024803 | 0.019802 | 26.276 | No |
| rs905884 | 10 | 76995904 | G/T | -0.103529 | 0.022083 | 0.108929 | 0.045026 | 0.069092 | 0.040857 | 0.045103 | 0.016509 | -0.072421 | 0.033299 | -0.017985 | 0.030620 | 21.979 | No |
| rs111869779 | 10 | 125956902 | G/T | -0.165835 | 0.032724 | 0.182307 | 0.066603 | 0.136401 | 0.061285 | -0.013525 | 0.024029 | -0.044064 | 0.048897 | 0.050166 | 0.045534 | 25.681 | No |
| rs80030908 | 13 | 55159898 | A/G | 0.259152 | 0.052739 | -0.302948 | 0.104780 | -0.205756 | 0.097944 | -0.033914 | 0.038931 | 0.131728 | 0.076334 | -0.033584 | 0.072055 | 24.146 | No |
| rs2967270 | 16 | 49178302 | C/T | -0.073733 | 0.015901 | 0.040895 | 0.031513 | 0.081467 | 0.028708 | 0.003559 | 0.011665 | -0.006898 | 0.023162 | -0.000735 | 0.021257 | 21.502 | No |
| rs9956387 | 18 | 44773382 | T/A | 0.066716 | 0.013856 | -0.053019 | 0.027703 | -0.011524 | 0.024976 | 0.001763 | 0.010254 | 0.009618 | 0.020448 | -0.009242 | 0.018517 | 23.184 | No |
| rs58970950 | 20 | 57164391 | C/A | -0.103746 | 0.021418 | 0.107286 | 0.042910 | 0.112190 | 0.039268 | -0.014707 | 0.015973 | -0.030323 | 0.031849 | 0.048188 | 0.029294 | 23.463 | No |

**Table S46:** Age at menarche → Migraine (14 SNPs, 0 at the stricter selection threshold)

| | | | | Exposure | | | | | | Outcome | | | | | | | |
|---|---|---|---|---|---|---|---|---|---|---|---|---|---|---|---|---|---|
| SNP | Chr | Position (bp) | EA/OA | $\hat{\gamma}_o$ | SE | $\hat{\gamma}_f$ | SE | $\hat{\gamma}_m$ | SE | $\hat{\beta}_o$ | SE | $\hat{\beta}_f$ | SE | $\hat{\beta}_m$ | SE | $F$ | Strict |
| rs113385727 | 1 | 72572991 | G/A | 0.132790 | 0.028667 | -0.116167 | 0.055722 | -0.096622 | 0.050523 | 0.004555 | 0.006844 | -0.013056 | 0.013651 | 0.008193 | 0.012547 | 21.457 | No |
| rs5026930 | 2 | 142341359 | G/A | -0.066080 | 0.014301 | 0.065565 | 0.028271 | 0.022760 | 0.025473 | 0.000439 | 0.003466 | 0.002532 | 0.006957 | -0.001790 | 0.006318 | 21.350 | No |
| rs9852717 | 3 | 20710007 | G/T | -0.086781 | 0.016162 | 0.088964 | 0.031765 | 0.066024 | 0.028613 | -0.003414 | 0.003915 | 0.012368 | 0.007776 | -0.007648 | 0.007121 | 28.831 | No |
| rs10053804 | 5 | 135638229 | T/G | 0.066746 | 0.014608 | -0.059314 | 0.028920 | -0.051532 | 0.025935 | 0.008409 | 0.003539 | -0.017381 | 0.007063 | 0.004338 | 0.006404 | 20.877 | No |
| rs851044 | 6 | 35972766 | A/G | 0.064364 | 0.013747 | -0.116116 | 0.027324 | -0.001891 | 0.024652 | -0.000626 | 0.003350 | -0.003012 | 0.006663 | 0.001939 | 0.006072 | 21.921 | No |
| rs314267 | 6 | 105419990 | C/T | -0.079009 | 0.014572 | -0.006674 | 0.029310 | -0.004832 | 0.026575 | 0.007663 | 0.003526 | -0.010140 | 0.007087 | -0.003547 | 0.006485 | 29.398 | No |
| rs73149081 | 7 | 78332992 | T/C | -0.209610 | 0.044056 | 0.165774 | 0.089985 | 0.248588 | 0.084287 | -0.005011 | 0.010627 | 0.001280 | 0.021588 | 0.004056 | 0.020015 | 22.637 | No |
| rs12352703 | 9 | 108917266 | T/G | -0.076675 | 0.014958 | 0.018421 | 0.030098 | 0.007069 | 0.027037 | -0.000372 | 0.003633 | 0.006737 | 0.007244 | -0.005881 | 0.006559 | 26.276 | No |
| rs905884 | 10 | 76995904 | G/T | -0.103529 | 0.022083 | 0.108929 | 0.045026 | 0.069092 | 0.040857 | 0.001312 | 0.005382 | 0.004762 | 0.011086 | -0.005736 | 0.010195 | 21.979 | No |
| rs111869779 | 10 | 125956902 | G/T | -0.165835 | 0.032724 | 0.182307 | 0.066603 | 0.136401 | 0.061285 | -0.007681 | 0.007873 | -0.006535 | 0.016146 | 0.018539 | 0.015116 | 25.681 | No |
| rs80030908 | 13 | 55159898 | A/G | 0.259152 | 0.052739 | -0.302948 | 0.104780 | -0.205756 | 0.097944 | -0.009166 | 0.012662 | 0.004771 | 0.024989 | 0.005551 | 0.023433 | 24.146 | No |
| rs2967270 | 16 | 49178302 | C/T | -0.073733 | 0.015901 | 0.040895 | 0.031513 | 0.081467 | 0.028708 | 0.004948 | 0.003824 | -0.010575 | 0.007714 | 0.004318 | 0.007070 | 21.502 | No |
| rs9956387 | 18 | 44773382 | T/A | 0.066716 | 0.013856 | -0.053019 | 0.027703 | -0.011524 | 0.024976 | 0.002432 | 0.003376 | 0.000311 | 0.006831 | -0.000101 | 0.006189 | 23.184 | No |
| rs58970950 | 20 | 57164391 | C/A | -0.103746 | 0.021418 | 0.107286 | 0.042910 | 0.112190 | 0.039268 | -0.012711 | 0.005171 | 0.012054 | 0.010415 | 0.011041 | 0.009564 | 23.463 | No |

**Table S47:** Age at menarche → Morningness (14 SNPs, 0 at the stricter selection threshold)

| | | | | Exposure | | | | | | Outcome | | | | | | | |
|---|---|---|---|---|---|---|---|---|---|---|---|---|---|---|---|---|---|
| SNP | Chr | Position (bp) | EA/OA | $\hat{\gamma}_o$ | SE | $\hat{\gamma}_f$ | SE | $\hat{\gamma}_m$ | SE | $\hat{\beta}_o$ | SE | $\hat{\beta}_f$ | SE | $\hat{\beta}_m$ | SE | $F$ | Strict |
| rs113385727 | 1 | 72572991 | G/A | 0.132790 | 0.028667 | -0.116167 | 0.055722 | -0.096622 | 0.050523 | 0.012750 | 0.021520 | -0.018732 | 0.042907 | -0.002975 | 0.039511 | 21.457 | No |
| rs5026930 | 2 | 142341359 | G/A | -0.066080 | 0.014301 | 0.065565 | 0.028271 | 0.022760 | 0.025473 | -0.006740 | 0.010889 | -0.016825 | 0.021914 | 0.028880 | 0.019889 | 21.350 | No |
| rs9852717 | 3 | 20710007 | G/T | -0.086781 | 0.016162 | 0.088964 | 0.031765 | 0.066024 | 0.028613 | 0.001874 | 0.012289 | -0.054145 | 0.024385 | 0.038945 | 0.022331 | 28.831 | No |
| rs10053804 | 5 | 135638229 | T/G | 0.066746 | 0.014608 | -0.059314 | 0.028920 | -0.051532 | 0.025935 | 0.008813 | 0.011108 | -0.013268 | 0.022311 | -0.007116 | 0.020244 | 20.877 | No |
| rs851044 | 6 | 35972766 | A/G | 0.064364 | 0.013747 | -0.116116 | 0.027324 | -0.001891 | 0.024652 | -0.003165 | 0.010507 | -0.009239 | 0.021061 | 0.024403 | 0.019201 | 21.921 | No |
| rs314267 | 6 | 105419990 | C/T | -0.079009 | 0.014572 | -0.006674 | 0.029310 | -0.004832 | 0.026575 | -0.010258 | 0.011074 | 0.052387 | 0.022308 | -0.022680 | 0.020426 | 29.398 | No |
| rs73149081 | 7 | 78332992 | T/C | -0.209610 | 0.044056 | 0.165774 | 0.089985 | 0.248588 | 0.084287 | 0.050176 | 0.033372 | -0.112791 | 0.068148 | 0.024469 | 0.062548 | 22.637 | No |
| rs12352703 | 9 | 108917266 | T/G | -0.076675 | 0.014958 | 0.018421 | 0.030098 | 0.007069 | 0.027037 | 0.009318 | 0.011405 | -0.018244 | 0.022816 | 0.010599 | 0.020650 | 26.276 | No |
| rs905884 | 10 | 76995904 | G/T | -0.103529 | 0.022083 | 0.108929 | 0.045026 | 0.069092 | 0.040857 | -0.023910 | 0.016924 | 0.040736 | 0.034731 | 0.016307 | 0.031969 | 21.979 | No |
| rs111869779 | 10 | 125956902 | G/T | -0.165835 | 0.032724 | 0.182307 | 0.066603 | 0.136401 | 0.061285 | 0.008628 | 0.024872 | -0.005358 | 0.050720 | -0.000947 | 0.047408 | 25.681 | No |
| rs80030908 | 13 | 55159898 | A/G | 0.259152 | 0.052739 | -0.302948 | 0.104780 | -0.205756 | 0.097944 | -0.028780 | 0.039810 | 0.086755 | 0.079449 | -0.011943 | 0.074441 | 24.146 | No |
| rs2967270 | 16 | 49178302 | C/T | -0.073733 | 0.015901 | 0.040895 | 0.031513 | 0.081467 | 0.028708 | -0.014817 | 0.012001 | -0.003853 | 0.024253 | 0.027990 | 0.022229 | 21.502 | No |
| rs9956387 | 18 | 44773382 | T/A | 0.066716 | 0.013856 | -0.053019 | 0.027703 | -0.011524 | 0.024976 | 0.023419 | 0.010590 | -0.021274 | 0.021381 | -0.005652 | 0.019408 | 23.184 | No |
| rs58970950 | 20 | 57164391 | C/A | -0.103746 | 0.021418 | 0.107286 | 0.042910 | 0.112190 | 0.039268 | 0.028572 | 0.016343 | -0.039657 | 0.032868 | -0.029857 | 0.030128 | 23.463 | No |

**Table S48:** Age at menarche → Myopia (14 SNPs, 0 at the stricter selection threshold)

| | | | | Exposure | | | | | | Outcome | | | | | | | |
|---|---|---|---|---|---|---|---|---|---|---|---|---|---|---|---|---|---|
| SNP | Chr | Position (bp) | EA/OA | $\hat{\gamma}_o$ | SE | $\hat{\gamma}_f$ | SE | $\hat{\gamma}_m$ | SE | $\hat{\beta}_o$ | SE | $\hat{\beta}_f$ | SE | $\hat{\beta}_m$ | SE | $F$ | Strict |
| rs113385727 | 1 | 72572991 | G/A | 0.132790 | 0.028667 | -0.116167 | 0.055722 | -0.096622 | 0.050523 | 0.011732 | 0.015930 | 0.003115 | 0.028018 | -0.027407 | 0.025341 | 21.457 | No |
| rs5026930 | 2 | 142341359 | G/A | -0.066080 | 0.014301 | 0.065565 | 0.028271 | 0.022760 | 0.025473 | 0.003832 | 0.008087 | 0.009883 | 0.014385 | -0.015341 | 0.012792 | 21.350 | No |
| rs9852717 | 3 | 20710007 | G/T | -0.086781 | 0.016162 | 0.088964 | 0.031765 | 0.066024 | 0.028613 | 0.009319 | 0.009113 | -0.005281 | 0.015941 | -0.011997 | 0.014358 | 28.831 | No |
| rs10053804 | 5 | 135638229 | T/G | 0.066746 | 0.014608 | -0.059314 | 0.028920 | -0.051532 | 0.025935 | 0.004478 | 0.008301 | -0.001101 | 0.014632 | -0.011530 | 0.013053 | 20.877 | No |
| rs851044 | 6 | 35972766 | A/G | 0.064364 | 0.013747 | -0.116116 | 0.027324 | -0.001891 | 0.024652 | 0.009006 | 0.007900 | -0.013971 | 0.013947 | -0.006412 | 0.012527 | 21.921 | No |
| rs314267 | 6 | 105419990 | C/T | -0.079009 | 0.014572 | -0.006674 | 0.029310 | -0.004832 | 0.026575 | 0.005340 | 0.008253 | 0.008030 | 0.014643 | -0.016210 | 0.013078 | 29.398 | No |
| rs73149081 | 7 | 78332992 | T/C | -0.209610 | 0.044056 | 0.165774 | 0.089985 | 0.248588 | 0.084287 | 0.033511 | 0.024019 | -0.006624 | 0.043680 | -0.046984 | 0.039410 | 22.637 | No |
| rs12352703 | 9 | 108917266 | T/G | -0.076675 | 0.014958 | 0.018421 | 0.030098 | 0.007069 | 0.027037 | -0.001225 | 0.008482 | -0.000225 | 0.015090 | -0.005439 | 0.013383 | 26.276 | No |
| rs905884 | 10 | 76995904 | G/T | -0.103529 | 0.022083 | 0.108929 | 0.045026 | 0.069092 | 0.040857 | -0.014006 | 0.012532 | 0.026838 | 0.023185 | 0.006266 | 0.021036 | 21.979 | No |
| rs111869779 | 10 | 125956902 | G/T | -0.165835 | 0.032724 | 0.182307 | 0.066603 | 0.136401 | 0.061285 | -0.001090 | 0.018237 | -0.014889 | 0.032593 | 0.023100 | 0.030229 | 25.681 | No |
| rs80030908 | 13 | 55159898 | A/G | 0.259152 | 0.052739 | -0.302948 | 0.104780 | -0.205756 | 0.097944 | -0.022648 | 0.029132 | 0.009860 | 0.051629 | 0.021600 | 0.048943 | 24.146 | No |
| rs2967270 | 16 | 49178302 | C/T | -0.073733 | 0.015901 | 0.040895 | 0.031513 | 0.081467 | 0.028708 | -0.000980 | 0.008962 | -0.012186 | 0.015681 | 0.020550 | 0.014349 | 21.502 | No |
| rs9956387 | 18 | 44773382 | T/A | 0.066716 | 0.013856 | -0.053019 | 0.027703 | -0.011524 | 0.024976 | -0.006020 | 0.007846 | -0.002589 | 0.013987 | 0.017392 | 0.012468 | 23.184 | No |
| rs58970950 | 20 | 57164391 | C/A | -0.103746 | 0.021418 | 0.107286 | 0.042910 | 0.112190 | 0.039268 | -0.000255 | 0.011928 | 0.001878 | 0.021323 | -0.006281 | 0.019204 | 23.463 | No |

**Table S49:** Age at menarche → Neuroticism (14 SNPs, 0 at the stricter selection threshold)

| | | | | Exposure | | | | | | Outcome | | | | | | | |
|---|---|---|---|---|---|---|---|---|---|---|---|---|---|---|---|---|---|
| SNP | Chr | Position (bp) | EA/OA | $\hat{\gamma}_o$ | SE | $\hat{\gamma}_f$ | SE | $\hat{\gamma}_m$ | SE | $\hat{\beta}_o$ | SE | $\hat{\beta}_f$ | SE | $\hat{\beta}_m$ | SE | $F$ | Strict |
| rs113385727 | 1 | 72572991 | G/A | 0.132790 | 0.028667 | -0.116167 | 0.055722 | -0.096622 | 0.050523 | -0.000907 | 0.023750 | 0.024249 | 0.046820 | -0.058979 | 0.042799 | 21.457 | No |
| rs5026930 | 2 | 142341359 | G/A | -0.066080 | 0.014301 | 0.065565 | 0.028271 | 0.022760 | 0.025473 | -0.002423 | 0.011999 | -0.000647 | 0.023978 | -0.001582 | 0.021750 | 21.350 | No |
| rs9852717 | 3 | 20710007 | G/T | -0.086781 | 0.016162 | 0.088964 | 0.031765 | 0.066024 | 0.028613 | 0.003958 | 0.013536 | 0.010010 | 0.026563 | -0.023143 | 0.024254 | 28.831 | No |
| rs10053804 | 5 | 135638229 | T/G | 0.066746 | 0.014608 | -0.059314 | 0.028920 | -0.051532 | 0.025935 | 0.013875 | 0.012250 | -0.034181 | 0.024417 | 0.013380 | 0.022132 | 20.877 | No |
| rs851044 | 6 | 35972766 | A/G | 0.064364 | 0.013747 | -0.116116 | 0.027324 | -0.001891 | 0.024652 | -0.002688 | 0.011565 | -0.026923 | 0.023012 | 0.027553 | 0.021008 | 21.921 | No |
| rs314267 | 6 | 105419990 | C/T | -0.079009 | 0.014572 | -0.006674 | 0.029310 | -0.004832 | 0.026575 | 0.000865 | 0.012221 | 0.046394 | 0.024330 | -0.034737 | 0.022219 | 29.398 | No |
| rs73149081 | 7 | 78332992 | T/C | -0.209610 | 0.044056 | 0.165774 | 0.089985 | 0.248588 | 0.084287 | 0.029000 | 0.036774 | -0.124300 | 0.074937 | 0.057245 | 0.068611 | 22.637 | No |
| rs12352703 | 9 | 108917266 | T/G | -0.076675 | 0.014958 | 0.018421 | 0.030098 | 0.007069 | 0.027037 | 0.010026 | 0.012521 | 0.019898 | 0.024783 | -0.034519 | 0.022390 | 26.276 | No |
| rs905884 | 10 | 76995904 | G/T | -0.103529 | 0.022083 | 0.108929 | 0.045026 | 0.069092 | 0.040857 | 0.012733 | 0.018677 | -0.002194 | 0.037703 | -0.033240 | 0.034719 | 21.979 | No |
| rs111869779 | 10 | 125956902 | G/T | -0.165835 | 0.032724 | 0.182307 | 0.066603 | 0.136401 | 0.061285 | 0.001588 | 0.027310 | -0.081981 | 0.055582 | 0.062711 | 0.051797 | 25.681 | No |
| rs80030908 | 13 | 55159898 | A/G | 0.259152 | 0.052739 | -0.302948 | 0.104780 | -0.205756 | 0.097944 | 0.082818 | 0.044231 | -0.117663 | 0.087887 | -0.043793 | 0.082430 | 24.146 | No |
| rs2967270 | 16 | 49178302 | C/T | -0.073733 | 0.015901 | 0.040895 | 0.031513 | 0.081467 | 0.028708 | -0.001809 | 0.013252 | -0.007692 | 0.026421 | 0.007063 | 0.024146 | 21.502 | No |
| rs9956387 | 18 | 44773382 | T/A | 0.066716 | 0.013856 | -0.053019 | 0.027703 | -0.011524 | 0.024976 | -0.007463 | 0.011683 | 0.011571 | 0.023355 | 0.003647 | 0.021139 | 23.184 | No |
| rs58970950 | 20 | 57164391 | C/A | -0.103746 | 0.021418 | 0.107286 | 0.042910 | 0.112190 | 0.039268 | -0.005329 | 0.018094 | 0.031061 | 0.036248 | -0.019473 | 0.033238 | 23.463 | No |

**Table S50:** Age at menarche $\rightarrow$ Non-HDL cholesterol (14 SNPs, 0 at the stricter selection threshold)

| | | | | Exposure | | | | | | Outcome | | | | | | | |
|---|---|---|---|---|---|---|---|---|---|---|---|---|---|---|---|---|---|
| SNP | Chr | Position (bp) | EA/OA | $\hat{\gamma}_o$ | SE | $\hat{\gamma}_f$ | SE | $\hat{\gamma}_m$ | SE | $\hat{\beta}_o$ | SE | $\hat{\beta}_f$ | SE | $\hat{\beta}_m$ | SE | $F$ | Strict |
| rs113385727 | 1 | 72572991 | G/A | 0.132790 | 0.028667 | -0.116167 | 0.055722 | -0.096622 | 0.050523 | -0.003841 | 0.021798 | -0.027206 | 0.043725 | 0.029554 | 0.040556 | 21.457 | No |
| rs5026930 | 2 | 142341359 | G/A | -0.066080 | 0.014301 | 0.065565 | 0.028271 | 0.022760 | 0.025473 | 0.019348 | 0.010918 | -0.019324 | 0.022226 | -0.023416 | 0.020248 | 21.350 | No |
| rs9852717 | 3 | 20710007 | G/T | -0.086781 | 0.016162 | 0.088964 | 0.031765 | 0.066024 | 0.028613 | 0.011671 | 0.012368 | -0.008023 | 0.024797 | -0.018367 | 0.022743 | 28.831 | No |
| rs10053804 | 5 | 135638229 | T/G | 0.066746 | 0.014608 | -0.059314 | 0.028920 | -0.051532 | 0.025935 | 0.013478 | 0.011167 | -0.022202 | 0.022558 | 0.004070 | 0.020520 | 20.877 | No |
| rs851044 | 6 | 35972766 | A/G | 0.064364 | 0.013747 | -0.116116 | 0.027324 | -0.001891 | 0.024652 | -0.007312 | 0.010552 | 0.009012 | 0.021304 | 0.011794 | 0.019488 | 21.921 | No |
| rs314267 | 6 | 105419990 | C/T | -0.079009 | 0.014572 | -0.006674 | 0.029310 | -0.004832 | 0.026575 | -0.025874 | 0.011131 | 0.045669 | 0.022593 | -0.002708 | 0.020772 | 29.398 | No |
| rs73149081 | 7 | 78332992 | T/C | -0.209610 | 0.044056 | 0.165774 | 0.089985 | 0.248588 | 0.084287 | -0.006257 | 0.033719 | -0.058853 | 0.068584 | 0.066681 | 0.063351 | 22.637 | No |
| rs12352703 | 9 | 108917266 | T/G | -0.076675 | 0.014958 | 0.018421 | 0.030098 | 0.007069 | 0.027037 | -0.015283 | 0.011486 | 0.042709 | 0.023154 | -0.002171 | 0.021033 | 26.276 | No |
| rs905884 | 10 | 76995904 | G/T | -0.103529 | 0.022083 | 0.108929 | 0.045026 | 0.069092 | 0.040857 | 0.010185 | 0.017098 | 0.041923 | 0.035362 | -0.065654 | 0.032730 | 21.979 | No |
| rs111869779 | 10 | 125956902 | G/T | -0.165835 | 0.032724 | 0.182307 | 0.066603 | 0.136401 | 0.061285 | 0.042304 | 0.025043 | -0.010849 | 0.051551 | -0.067446 | 0.048629 | 25.681 | No |
| rs80030908 | 13 | 55159898 | A/G | 0.259152 | 0.052739 | -0.302948 | 0.104780 | -0.205756 | 0.097944 | -0.021663 | 0.040259 | 0.037312 | 0.081558 | 0.001937 | 0.076005 | 24.146 | No |
| rs2967270 | 16 | 49178302 | C/T | -0.073733 | 0.015901 | 0.040895 | 0.031513 | 0.081467 | 0.028708 | -0.005510 | 0.012110 | -0.004584 | 0.024516 | 0.021082 | 0.022458 | 21.502 | No |
| rs9956387 | 18 | 44773382 | T/A | 0.066716 | 0.013856 | -0.053019 | 0.027703 | -0.011524 | 0.024976 | -0.004971 | 0.010630 | 0.008022 | 0.021597 | 0.003689 | 0.019683 | 23.184 | No |
| rs58970950 | 20 | 57164391 | C/A | -0.103746 | 0.021418 | 0.107286 | 0.042910 | 0.112190 | 0.039268 | 0.006968 | 0.016544 | 0.040766 | 0.033421 | -0.055541 | 0.030750 | 23.463 | No |

**Table S51:** Age at menarche $\rightarrow$ Number of children (14 SNPs, 0 at the stricter selection threshold)

| | | | | Exposure | | | | | | Outcome | | | | | | | |
|---|---|---|---|---|---|---|---|---|---|---|---|---|---|---|---|---|---|
| SNP | Chr | Position (bp) | EA/OA | $\hat{\gamma}_o$ | SE | $\hat{\gamma}_f$ | SE | $\hat{\gamma}_m$ | SE | $\hat{\beta}_o$ | SE | $\hat{\beta}_f$ | SE | $\hat{\beta}_m$ | SE | $F$ | Strict |
| rs113385727 | 1 | 72572991 | G/A | 0.132790 | 0.028667 | -0.116167 | 0.055722 | -0.096622 | 0.050523 | -0.011395 | 0.021301 | 0.000153 | 0.042503 | 0.038429 | 0.039139 | 21.457 | No |
| rs5026930 | 2 | 142341359 | G/A | -0.066080 | 0.014301 | 0.065565 | 0.028271 | 0.022760 | 0.025473 | -0.016807 | 0.010783 | 0.022909 | 0.021726 | 0.007394 | 0.019715 | 21.350 | No |
| rs9852717 | 3 | 20710007 | G/T | -0.086781 | 0.016162 | 0.088964 | 0.031765 | 0.066024 | 0.028613 | -0.008581 | 0.012176 | 0.019329 | 0.024173 | -0.000049 | 0.022141 | 28.831 | No |
| rs10053804 | 5 | 135638229 | T/G | 0.066746 | 0.014608 | -0.059314 | 0.028920 | -0.051532 | 0.025935 | 0.000619 | 0.010997 | -0.010767 | 0.022108 | 0.009530 | 0.020064 | 20.877 | No |
| rs851044 | 6 | 35972766 | A/G | 0.064364 | 0.013747 | -0.116116 | 0.027324 | -0.001891 | 0.024652 | 0.000396 | 0.010398 | -0.022644 | 0.020868 | 0.013310 | 0.019029 | 21.921 | No |
| rs314267 | 6 | 105419990 | C/T | -0.079009 | 0.014572 | -0.006674 | 0.029310 | -0.004832 | 0.026575 | -0.011949 | 0.010960 | 0.028201 | 0.022104 | 0.005994 | 0.020245 | 29.398 | No |
| rs73149081 | 7 | 78332992 | T/C | -0.209610 | 0.044056 | 0.165774 | 0.089985 | 0.248588 | 0.084287 | 0.036266 | 0.033057 | -0.083326 | 0.067519 | 0.016138 | 0.061976 | 22.637 | No |
| rs12352703 | 9 | 108917266 | T/G | -0.076675 | 0.014958 | 0.018421 | 0.030098 | 0.007069 | 0.027037 | -0.023369 | 0.011290 | 0.013815 | 0.022611 | 0.035986 | 0.020469 | 26.276 | No |
| rs905884 | 10 | 76995904 | G/T | -0.103529 | 0.022083 | 0.108929 | 0.045026 | 0.069092 | 0.040857 | -0.009980 | 0.016743 | -0.000826 | 0.034401 | 0.031933 | 0.031677 | 21.979 | No |
| rs111869779 | 10 | 125956902 | G/T | -0.165835 | 0.032724 | 0.182307 | 0.066603 | 0.136401 | 0.061285 | -0.039586 | 0.024640 | 0.062487 | 0.050291 | -0.001282 | 0.047003 | 25.681 | No |
| rs80030908 | 13 | 55159898 | A/G | 0.259152 | 0.052739 | -0.302948 | 0.104780 | -0.205756 | 0.097944 | -0.015365 | 0.039489 | 0.143252 | 0.079056 | -0.112193 | 0.074200 | 24.146 | No |
| rs2967270 | 16 | 49178302 | C/T | -0.073733 | 0.015901 | 0.040895 | 0.031513 | 0.081467 | 0.028708 | -0.006781 | 0.011880 | -0.014648 | 0.024035 | 0.015693 | 0.022039 | 21.502 | No |
| rs9956387 | 18 | 44773382 | T/A | 0.066716 | 0.013856 | -0.053019 | 0.027703 | -0.011524 | 0.024976 | 0.012058 | 0.010482 | -0.015665 | 0.021192 | -0.010367 | 0.019239 | 23.184 | No |
| rs58970950 | 20 | 57164391 | C/A | -0.103746 | 0.021418 | 0.107286 | 0.042910 | 0.112190 | 0.039268 | 0.000504 | 0.016181 | -0.021777 | 0.032573 | 0.012541 | 0.029868 | 23.463 | No |

**Table S52:** Age at menarche → Self-rated health (14 SNPs, 0 at the stricter selection threshold)

| | | | | Exposure | | | | | | Outcome | | | | | | | |
|---|---|---|---|---|---|---|---|---|---|---|---|---|---|---|---|---|---|
| SNP | Chr | Position (bp) | EA/OA | $\hat{\gamma}_o$ | SE | $\hat{\gamma}_f$ | SE | $\hat{\gamma}_m$ | SE | $\hat{\beta}_o$ | SE | $\hat{\beta}_f$ | SE | $\hat{\beta}_m$ | SE | $F$ | Strict |
| rs113385727 | 1 | 72572991 | G/A | 0.132790 | 0.028667 | -0.116167 | 0.055722 | -0.096622 | 0.050523 | -0.019755 | 0.021415 | 0.077814 | 0.042725 | 0.005609 | 0.039439 | 21.457 | No |
| rs5026930 | 2 | 142341359 | G/A | -0.066080 | 0.014301 | 0.065565 | 0.028271 | 0.022760 | 0.025473 | -0.003174 | 0.010816 | 0.012868 | 0.021769 | -0.012639 | 0.019771 | 21.350 | No |
| rs9852717 | 3 | 20710007 | G/T | -0.086781 | 0.016162 | 0.088964 | 0.031765 | 0.066024 | 0.028613 | 0.004976 | 0.012215 | -0.000274 | 0.024247 | -0.020816 | 0.022214 | 28.831 | No |
| rs10053804 | 5 | 135638229 | T/G | 0.066746 | 0.014608 | -0.059314 | 0.028920 | -0.051532 | 0.025935 | -0.009243 | 0.011032 | -0.003838 | 0.022172 | 0.011396 | 0.020131 | 20.877 | No |
| rs851044 | 6 | 35972766 | A/G | 0.064364 | 0.013747 | -0.116116 | 0.027324 | -0.001891 | 0.024652 | 0.006838 | 0.010429 | -0.045249 | 0.020923 | 0.032874 | 0.019093 | 21.921 | No |
| rs314267 | 6 | 105419990 | C/T | -0.079009 | 0.014572 | -0.006674 | 0.029310 | -0.004832 | 0.026575 | -0.003421 | 0.011002 | 0.038800 | 0.022165 | -0.029377 | 0.020312 | 29.398 | No |
| rs73149081 | 7 | 78332992 | T/C | -0.209610 | 0.044056 | 0.165774 | 0.089985 | 0.248588 | 0.084287 | -0.019137 | 0.033147 | 0.014799 | 0.067685 | 0.003092 | 0.062148 | 22.637 | No |
| rs12352703 | 9 | 108917266 | T/G | -0.076675 | 0.014958 | 0.018421 | 0.030098 | 0.007069 | 0.027037 | -0.017189 | 0.011327 | -0.002256 | 0.022668 | 0.030465 | 0.020535 | 26.276 | No |
| rs905884 | 10 | 76995904 | G/T | -0.103529 | 0.022083 | 0.108929 | 0.045026 | 0.069092 | 0.040857 | -0.011813 | 0.016819 | 0.030599 | 0.034510 | -0.010237 | 0.031815 | 21.979 | No |
| rs111869779 | 10 | 125956902 | G/T | -0.165835 | 0.032724 | 0.182307 | 0.066603 | 0.136401 | 0.061285 | 0.003049 | 0.024771 | 0.040280 | 0.050435 | -0.035015 | 0.047155 | 25.681 | No |
| rs80030908 | 13 | 55159898 | A/G | 0.259152 | 0.052739 | -0.302948 | 0.104780 | -0.205756 | 0.097944 | 0.008802 | 0.039586 | 0.079391 | 0.078930 | -0.086904 | 0.073977 | 24.146 | No |
| rs2967270 | 16 | 49178302 | C/T | -0.073733 | 0.015901 | 0.040895 | 0.031513 | 0.081467 | 0.028708 | 0.014685 | 0.011933 | -0.005104 | 0.024135 | -0.013702 | 0.022115 | 21.502 | No |
| rs9956387 | 18 | 44773382 | T/A | 0.066716 | 0.013856 | -0.053019 | 0.027703 | -0.011524 | 0.024976 | -0.008670 | 0.010514 | 0.029268 | 0.021239 | 0.000556 | 0.019298 | 23.184 | No |
| rs58970950 | 20 | 57164391 | C/A | -0.103746 | 0.021418 | 0.107286 | 0.042910 | 0.112190 | 0.039268 | 0.024120 | 0.016270 | -0.064691 | 0.032749 | 0.019646 | 0.030020 | 23.463 | No |

**Table S53:** Age at menarche → Subjective well-being (14 SNPs, 0 at the stricter selection threshold)

| | | | | Exposure | | | | | | Outcome | | | | | | | |
|---|---|---|---|---|---|---|---|---|---|---|---|---|---|---|---|---|---|
| SNP | Chr | Position (bp) | EA/OA | $\hat{\gamma}_o$ | SE | $\hat{\gamma}_f$ | SE | $\hat{\gamma}_m$ | SE | $\hat{\beta}_o$ | SE | $\hat{\beta}_f$ | SE | $\hat{\beta}_m$ | SE | $F$ | Strict |
| rs113385727 | 1 | 72572991 | G/A | 0.132790 | 0.028667 | -0.116167 | 0.055722 | -0.096622 | 0.050523 | -0.063153 | 0.034915 | 0.022271 | 0.069706 | 0.133218 | 0.064003 | 21.457 | No |
| rs5026930 | 2 | 142341359 | G/A | -0.066080 | 0.014301 | 0.065565 | 0.028271 | 0.022760 | 0.025473 | -0.027219 | 0.017635 | 0.054904 | 0.034574 | 0.006857 | 0.031607 | 21.350 | No |
| rs9852717 | 3 | 20710007 | G/T | -0.086781 | 0.016162 | 0.088964 | 0.031765 | 0.066024 | 0.028613 | 0.013435 | 0.019651 | -0.077111 | 0.038467 | 0.047314 | 0.035983 | 28.831 | No |
| rs10053804 | 5 | 135638229 | T/G | 0.066746 | 0.014608 | -0.059314 | 0.028920 | -0.051532 | 0.025935 | -0.034914 | 0.017825 | 0.007686 | 0.034875 | 0.057098 | 0.032228 | 20.877 | No |
| rs851044 | 6 | 35972766 | A/G | 0.064364 | 0.013747 | -0.116116 | 0.027324 | -0.001891 | 0.024652 | -0.007327 | 0.016934 | 0.012548 | 0.033399 | 0.005030 | 0.030850 | 21.921 | No |
| rs314267 | 6 | 105419990 | C/T | -0.079009 | 0.014572 | -0.006674 | 0.029310 | -0.004832 | 0.026575 | -0.005121 | 0.017864 | 0.015173 | 0.035315 | -0.006272 | 0.032521 | 29.398 | No |
| rs73149081 | 7 | 78332992 | T/C | -0.209610 | 0.044056 | 0.165774 | 0.089985 | 0.248588 | 0.084287 | -0.018943 | 0.053435 | 0.084024 | 0.103627 | -0.069030 | 0.100553 | 22.637 | No |
| rs12352703 | 9 | 108917266 | T/G | -0.076675 | 0.014958 | 0.018421 | 0.030098 | 0.007069 | 0.027037 | -0.000395 | 0.018153 | 0.016771 | 0.036032 | -0.000809 | 0.033104 | 26.276 | No |
| rs905884 | 10 | 76995904 | G/T | -0.103529 | 0.022083 | 0.108929 | 0.045026 | 0.069092 | 0.040857 | -0.006925 | 0.026946 | -0.010243 | 0.057221 | 0.022472 | 0.052424 | 21.979 | No |
| rs111869779 | 10 | 125956902 | G/T | -0.165835 | 0.032724 | 0.182307 | 0.066603 | 0.136401 | 0.061285 | 0.076860 | 0.039086 | 0.020041 | 0.077568 | -0.195350 | 0.073333 | 25.681 | No |
| rs80030908 | 13 | 55159898 | A/G | 0.259152 | 0.052739 | -0.302948 | 0.104780 | -0.205756 | 0.097944 | 0.074105 | 0.064296 | -0.140338 | 0.128783 | 0.005728 | 0.123111 | 24.146 | No |
| rs2967270 | 16 | 49178302 | C/T | -0.073733 | 0.015901 | 0.040895 | 0.031513 | 0.081467 | 0.028708 | 0.011971 | 0.019219 | -0.039282 | 0.037828 | 0.035748 | 0.035356 | 21.502 | No |
| rs9956387 | 18 | 44773382 | T/A | 0.066716 | 0.013856 | -0.053019 | 0.027703 | -0.011524 | 0.024976 | 0.007932 | 0.016927 | 0.024669 | 0.033793 | -0.036258 | 0.031095 | 23.184 | No |
| rs58970950 | 20 | 57164391 | C/A | -0.103746 | 0.021418 | 0.107286 | 0.042910 | 0.112190 | 0.039268 | -0.016179 | 0.025908 | -0.037966 | 0.051749 | 0.075805 | 0.047958 | 23.463 | No |

**Table S54:** Age at menarche → Systolic blood pressure (14 SNPs, 0 at the stricter selection threshold)

| | | | | Exposure | | | | | | Outcome | | | | | | | |
|---|---|---|---|---|---|---|---|---|---|---|---|---|---|---|---|---|---|
| SNP | Chr | Position (bp) | EA/OA | $\hat{\gamma}_o$ | SE | $\hat{\gamma}_f$ | SE | $\hat{\gamma}_m$ | SE | $\hat{\beta}_o$ | SE | $\hat{\beta}_f$ | SE | $\hat{\beta}_m$ | SE | $F$ | Strict |
| rs113385727 | 1 | 72572991 | G/A | 0.132790 | 0.028667 | -0.116167 | 0.055722 | -0.096622 | 0.050523 | 0.000133 | 0.021404 | 0.011380 | 0.042942 | -0.009945 | 0.039639 | 21.457 | No |
| rs5026930 | 2 | 142341359 | G/A | -0.066080 | 0.014301 | 0.065565 | 0.028271 | 0.022760 | 0.025473 | -0.024907 | 0.010768 | 0.031612 | 0.021874 | 0.021003 | 0.019908 | 21.350 | No |
| rs9852717 | 3 | 20710007 | G/T | -0.086781 | 0.016162 | 0.088964 | 0.031765 | 0.066024 | 0.028613 | 0.012714 | 0.012181 | -0.036810 | 0.024391 | 0.026467 | 0.022351 | 28.831 | No |
| rs10053804 | 5 | 135638229 | T/G | 0.066746 | 0.014608 | -0.059314 | 0.028920 | -0.051532 | 0.025935 | -0.004389 | 0.011005 | -0.003443 | 0.022270 | 0.001797 | 0.020251 | 20.877 | No |
| rs851044 | 6 | 35972766 | A/G | 0.064364 | 0.013747 | -0.116116 | 0.027324 | -0.001891 | 0.024652 | -0.005603 | 0.010386 | 0.009991 | 0.021027 | 0.000838 | 0.019221 | 21.921 | No |
| rs314267 | 6 | 105419990 | C/T | -0.079009 | 0.014572 | -0.006674 | 0.029310 | -0.004832 | 0.026575 | 0.002611 | 0.010966 | -0.008540 | 0.022322 | -0.001667 | 0.020468 | 29.398 | No |
| rs73149081 | 7 | 78332992 | T/C | -0.209610 | 0.044056 | 0.165774 | 0.089985 | 0.248588 | 0.084287 | 0.054076 | 0.033229 | -0.062216 | 0.068042 | -0.047531 | 0.062683 | 22.637 | No |
| rs12352703 | 9 | 108917266 | T/G | -0.076675 | 0.014958 | 0.018421 | 0.030098 | 0.007069 | 0.027037 | -0.001067 | 0.011299 | -0.010596 | 0.022808 | 0.006912 | 0.020693 | 26.276 | No |
| rs905884 | 10 | 76995904 | G/T | -0.103529 | 0.022083 | 0.108929 | 0.045026 | 0.069092 | 0.040857 | -0.000467 | 0.016801 | 0.004765 | 0.034648 | 0.000633 | 0.031916 | 21.979 | No |
| rs111869779 | 10 | 125956902 | G/T | -0.165835 | 0.032724 | 0.182307 | 0.066603 | 0.136401 | 0.061285 | 0.031286 | 0.024681 | -0.080656 | 0.050628 | 0.018634 | 0.047468 | 25.681 | No |
| rs80030908 | 13 | 55159898 | A/G | 0.259152 | 0.052739 | -0.302948 | 0.104780 | -0.205756 | 0.097944 | 0.028297 | 0.039439 | 0.037601 | 0.079228 | -0.068058 | 0.074256 | 24.146 | No |
| rs2967270 | 16 | 49178302 | C/T | -0.073733 | 0.015901 | 0.040895 | 0.031513 | 0.081467 | 0.028708 | -0.006615 | 0.011897 | 0.011470 | 0.024200 | 0.004905 | 0.022206 | 21.502 | No |
| rs9956387 | 18 | 44773382 | T/A | 0.066716 | 0.013856 | -0.053019 | 0.027703 | -0.011524 | 0.024976 | -0.007119 | 0.010465 | 0.007306 | 0.021339 | -0.003359 | 0.019421 | 23.184 | No |
| rs58970950 | 20 | 57164391 | C/A | -0.103746 | 0.021418 | 0.107286 | 0.042910 | 0.112190 | 0.039268 | 0.005418 | 0.016259 | -0.007801 | 0.032895 | -0.008269 | 0.030165 | 23.463 | No |

### Asthma

**Table S55:** Asthma → Age at first birth (11 SNPs, 3 at the stricter selection threshold)

| | | | | Exposure | | | | | | Outcome | | | | | | | |
|---|---|---|---|---|---|---|---|---|---|---|---|---|---|---|---|---|---|
| SNP | Chr | Position (bp) | EA/OA | $\hat{\gamma}_o$ | SE | $\hat{\gamma}_f$ | SE | $\hat{\gamma}_m$ | SE | $\hat{\beta}_o$ | SE | $\hat{\beta}_f$ | SE | $\hat{\beta}_m$ | SE | $F$ | Strict |
| rs59899263 | 3 | 129332022 | C/T | 0.028414 | 0.006198 | -0.033760 | 0.012508 | -0.021315 | 0.011624 | -0.001817 | 0.025129 | 0.031457 | 0.053707 | -0.030939 | 0.050262 | 21.017 | No |
| rs114937106 | 5 | 9786634 | T/C | 0.044947 | 0.009751 | -0.045119 | 0.019696 | -0.045355 | 0.018508 | -0.010014 | 0.040958 | -0.081384 | 0.086063 | 0.137883 | 0.081515 | 21.247 | No |
| rs17624321 | 5 | 110453076 | G/A | 0.021186 | 0.003845 | -0.018366 | 0.007739 | -0.001885 | 0.007228 | -0.002752 | 0.015924 | -0.020269 | 0.033762 | 0.038245 | 0.031834 | 30.360 | Yes |
| rs9275210 | 6 | 32657817 | T/C | 0.019647 | 0.003923 | -0.000615 | 0.007895 | -0.009356 | 0.007165 | 0.007671 | 0.016067 | -0.068694 | 0.033679 | 0.031234 | 0.030441 | 25.082 | No |
| rs76403655 | 6 | 167761959 | G/C | -0.054425 | 0.011357 | 0.041207 | 0.022128 | 0.059542 | 0.020689 | -0.023989 | 0.046395 | -0.045423 | 0.094940 | 0.087436 | 0.089200 | 22.965 | No |
| rs72699191 | 9 | 6211813 | C/T | 0.023885 | 0.005134 | -0.011741 | 0.010253 | -0.002592 | 0.009452 | 0.008436 | 0.020891 | 0.008188 | 0.044255 | -0.024478 | 0.041023 | 21.644 | No |
| rs2760206 | 10 | 9101436 | G/A | 0.022994 | 0.004040 | -0.005931 | 0.008088 | -0.023936 | 0.007333 | -0.001879 | 0.016746 | -0.034844 | 0.034917 | 0.028380 | 0.031664 | 32.394 | Yes |
| rs3758587 | 10 | 98946244 | A/G | -0.019021 | 0.004149 | 0.004953 | 0.008286 | 0.027717 | 0.007738 | 0.018311 | 0.017190 | 0.019257 | 0.036480 | -0.061368 | 0.033887 | 21.017 | No |
| rs7130588 | 11 | 76270683 | G/A | 0.017676 | 0.003837 | -0.009898 | 0.007744 | -0.004801 | 0.007181 | -0.007680 | 0.015910 | 0.026684 | 0.033484 | -0.022970 | 0.031107 | 21.222 | No |
| rs35032408 | 16 | 11215424 | G/T | -0.024726 | 0.004725 | 0.012778 | 0.009447 | 0.013551 | 0.008630 | -0.005587 | 0.019514 | 0.049430 | 0.040570 | -0.020917 | 0.037017 | 27.384 | No |
| rs4821837 | 22 | 39210829 | A/G | 0.022592 | 0.003916 | -0.011540 | 0.007852 | -0.028153 | 0.007095 | -0.002089 | 0.016153 | 0.037556 | 0.033904 | -0.031100 | 0.030480 | 33.283 | Yes |

**Table S56:** Asthma → Age at menarche (11 SNPs, 3 at the stricter selection threshold)

| | | | | Exposure | | | | | | Outcome | | | | | | | |
|---|---|---|---|---|---|---|---|---|---|---|---|---|---|---|---|---|---|
| SNP | Chr | Position (bp) | EA/OA | $\hat{\gamma}_o$ | SE | $\hat{\gamma}_f$ | SE | $\hat{\gamma}_m$ | SE | $\hat{\beta}_o$ | SE | $\hat{\beta}_f$ | SE | $\hat{\beta}_m$ | SE | $F$ | Strict |
| rs59899263 | 3 | 129332022 | C/T | 0.028414 | 0.006198 | -0.033760 | 0.012508 | -0.021315 | 0.011624 | 0.020667 | 0.021742 | -0.014996 | 0.044211 | -0.023860 | 0.040757 | 21.017 | No |
| rs114937106 | 5 | 9786634 | T/C | 0.044947 | 0.009751 | -0.045119 | 0.019696 | -0.045355 | 0.018508 | 0.066985 | 0.034882 | -0.085944 | 0.071254 | -0.037699 | 0.066342 | 21.247 | No |
| rs17624321 | 5 | 110453076 | G/A | 0.021186 | 0.003845 | -0.018366 | 0.007739 | -0.001885 | 0.007228 | -0.001340 | 0.013678 | -0.008792 | 0.027381 | 0.008802 | 0.025500 | 30.360 | Yes |
| rs9275210 | 6 | 32657817 | T/C | 0.019647 | 0.003923 | -0.000615 | 0.007895 | -0.009356 | 0.007165 | 0.026147 | 0.013850 | -0.022091 | 0.027598 | 0.001485 | 0.024795 | 25.082 | No |
| rs76403655 | 6 | 167761959 | G/C | -0.054425 | 0.011357 | 0.041207 | 0.022128 | 0.059542 | 0.020689 | -0.027699 | 0.040352 | 0.090845 | 0.078678 | -0.005664 | 0.072593 | 22.965 | No |
| rs72699191 | 9 | 6211813 | C/T | 0.023885 | 0.005134 | -0.011741 | 0.010253 | -0.002592 | 0.009452 | -0.022937 | 0.018107 | 0.052482 | 0.035864 | -0.001266 | 0.032911 | 21.644 | No |
| rs2760206 | 10 | 9101436 | G/A | 0.022994 | 0.004040 | -0.005931 | 0.008088 | -0.023936 | 0.007333 | -0.015150 | 0.014295 | 0.019051 | 0.028490 | 0.013892 | 0.025608 | 32.394 | Yes |
| rs3758587 | 10 | 98946244 | A/G | -0.019021 | 0.004149 | 0.004953 | 0.008286 | 0.027717 | 0.007738 | 0.026323 | 0.014750 | -0.022883 | 0.029387 | -0.030325 | 0.027224 | 21.017 | No |
| rs7130588 | 11 | 76270683 | G/A | 0.017676 | 0.003837 | -0.009898 | 0.007744 | -0.004801 | 0.007181 | 0.003876 | 0.013620 | 0.010284 | 0.027440 | -0.001089 | 0.025346 | 21.222 | No |
| rs35032408 | 16 | 11215424 | G/T | -0.024726 | 0.004725 | 0.012778 | 0.009447 | 0.013551 | 0.008630 | 0.023460 | 0.016673 | -0.016482 | 0.033169 | -0.026993 | 0.030184 | 27.384 | No |
| rs4821837 | 22 | 39210829 | A/G | 0.022592 | 0.003916 | -0.011540 | 0.007852 | -0.028153 | 0.007095 | -0.029952 | 0.013809 | 0.034381 | 0.027498 | 0.027656 | 0.024560 | 33.283 | Yes |

**Table S57:** Asthma $\rightarrow$ BMI (11 SNPs, 3 at the stricter selection threshold)

| | | | | Exposure | | | | | | Outcome | | | | | | | |
|---|---|---|---|---|---|---|---|---|---|---|---|---|---|---|---|---|---|
| SNP | Chr | Position (bp) | EA/OA | $\hat{\gamma}_o$ | SE | $\hat{\gamma}_f$ | SE | $\hat{\gamma}_m$ | SE | $\hat{\beta}_o$ | SE | $\hat{\beta}_f$ | SE | $\hat{\beta}_m$ | SE | $F$ | Strict |
| rs59899263 | 3 | 129332022 | C/T | 0.028414 | 0.006198 | -0.033760 | 0.012508 | -0.021315 | 0.011624 | -0.011915 | 0.016035 | 0.021543 | 0.032650 | 0.008934 | 0.030408 | 21.017 | No |
| rs114937106 | 5 | 9786634 | T/C | 0.044947 | 0.009751 | -0.045119 | 0.019696 | -0.045355 | 0.018508 | 0.037331 | 0.025339 | -0.015076 | 0.051515 | -0.064687 | 0.048401 | 21.247 | No |
| rs17624321 | 5 | 110453076 | G/A | 0.021186 | 0.003845 | -0.018366 | 0.007739 | -0.001885 | 0.007228 | 0.012632 | 0.009999 | -0.019425 | 0.020252 | -0.008496 | 0.018921 | 30.360 | Yes |
| rs9275210 | 6 | 32657817 | T/C | 0.019647 | 0.003923 | -0.000615 | 0.007895 | -0.009356 | 0.007165 | 0.007249 | 0.010094 | 0.006457 | 0.020576 | -0.022257 | 0.018735 | 25.082 | No |
| rs76403655 | 6 | 167761959 | G/C | -0.054425 | 0.011357 | 0.041207 | 0.022128 | 0.059542 | 0.020689 | -0.031434 | 0.029432 | -0.015209 | 0.057859 | 0.080768 | 0.054318 | 22.965 | No |
| rs72699191 | 9 | 6211813 | C/T | 0.023885 | 0.005134 | -0.011741 | 0.010253 | -0.002592 | 0.009452 | 0.006815 | 0.013272 | -0.043564 | 0.026741 | 0.023515 | 0.024719 | 21.644 | No |
| rs2760206 | 10 | 9101436 | G/A | 0.022994 | 0.004040 | -0.005931 | 0.008088 | -0.023936 | 0.007333 | -0.001938 | 0.010391 | 0.010814 | 0.021027 | -0.005251 | 0.019109 | 32.394 | Yes |
| rs3758587 | 10 | 98946244 | A/G | -0.019021 | 0.004149 | 0.004953 | 0.008286 | 0.027717 | 0.007738 | -0.016680 | 0.010782 | 0.034725 | 0.021693 | 0.006277 | 0.020276 | 21.017 | No |
| rs7130588 | 11 | 76270683 | G/A | 0.017676 | 0.003837 | -0.009898 | 0.007744 | -0.004801 | 0.007181 | 0.000679 | 0.009970 | -0.003479 | 0.020247 | -0.005109 | 0.018798 | 21.222 | No |
| rs35032408 | 16 | 11215424 | G/T | -0.024726 | 0.004725 | 0.012778 | 0.009447 | 0.013551 | 0.008630 | -0.012370 | 0.012196 | 0.008888 | 0.024657 | 0.011711 | 0.022579 | 27.384 | No |
| rs4821837 | 22 | 39210829 | A/G | 0.022592 | 0.003916 | -0.011540 | 0.007852 | -0.028153 | 0.007095 | -0.016958 | 0.010062 | 0.009517 | 0.020385 | 0.017167 | 0.018496 | 33.283 | Yes |

**Table S58:** Asthma $\rightarrow$ Cigarettes per day (11 SNPs, 3 at the stricter selection threshold)

| | | | | Exposure | | | | | | Outcome | | | | | | | |
|---|---|---|---|---|---|---|---|---|---|---|---|---|---|---|---|---|---|
| SNP | Chr | Position (bp) | EA/OA | $\hat{\gamma}_o$ | SE | $\hat{\gamma}_f$ | SE | $\hat{\gamma}_m$ | SE | $\hat{\beta}_o$ | SE | $\hat{\beta}_f$ | SE | $\hat{\beta}_m$ | SE | $F$ | Strict |
| rs59899263 | 3 | 129332022 | C/T | 0.028414 | 0.006198 | -0.033760 | 0.012508 | -0.021315 | 0.011624 | -0.040656 | 0.030235 | 0.130970 | 0.065168 | -0.068323 | 0.058981 | 21.017 | No |
| rs114937106 | 5 | 9786634 | T/C | 0.044947 | 0.009751 | -0.045119 | 0.019696 | -0.045355 | 0.018508 | 0.022157 | 0.048101 | 0.003837 | 0.097109 | -0.065096 | 0.090175 | 21.247 | No |
| rs17624321 | 5 | 110453076 | G/A | 0.021186 | 0.003845 | -0.018366 | 0.007739 | -0.001885 | 0.007228 | -0.010489 | 0.018552 | 0.039599 | 0.039800 | -0.012383 | 0.037341 | 30.360 | Yes |
| rs9275210 | 6 | 32657817 | T/C | 0.019647 | 0.003923 | -0.000615 | 0.007895 | -0.009356 | 0.007165 | 0.016323 | 0.018927 | -0.034146 | 0.041010 | 0.000707 | 0.037241 | 25.082 | No |
| rs76403655 | 6 | 167761959 | G/C | -0.054425 | 0.011357 | 0.041207 | 0.022128 | 0.059542 | 0.020689 | -0.042185 | 0.054093 | -0.039029 | 0.107902 | 0.130727 | 0.100228 | 22.965 | No |
| rs72699191 | 9 | 6211813 | C/T | 0.023885 | 0.005134 | -0.011741 | 0.010253 | -0.002592 | 0.009452 | 0.016405 | 0.024735 | -0.080425 | 0.053149 | 0.034255 | 0.048689 | 21.644 | No |
| rs2760206 | 10 | 9101436 | G/A | 0.022994 | 0.004040 | -0.005931 | 0.008088 | -0.023936 | 0.007333 | 0.019067 | 0.019867 | -0.020692 | 0.042588 | -0.030500 | 0.038526 | 32.394 | Yes |
| rs3758587 | 10 | 98946244 | A/G | -0.019021 | 0.004149 | 0.004953 | 0.008286 | 0.027717 | 0.007738 | 0.022554 | 0.020030 | -0.055790 | 0.042670 | 0.017673 | 0.039831 | 21.017 | No |
| rs7130588 | 11 | 76270683 | G/A | 0.017676 | 0.003837 | -0.009898 | 0.007744 | -0.004801 | 0.007181 | -0.009313 | 0.018536 | 0.035458 | 0.040364 | -0.019790 | 0.037496 | 21.222 | No |
| rs35032408 | 16 | 11215424 | G/T | -0.024726 | 0.004725 | 0.012778 | 0.009447 | 0.013551 | 0.008630 | -0.007471 | 0.023283 | -0.021749 | 0.049674 | 0.030341 | 0.044908 | 27.384 | No |
| rs4821837 | 22 | 39210829 | A/G | 0.022592 | 0.003916 | -0.011540 | 0.007852 | -0.028153 | 0.007095 | -0.013533 | 0.018978 | 0.032696 | 0.040159 | -0.011922 | 0.036309 | 33.283 | Yes |

**Table S59:** Asthma → Cognitive performance (11 SNPs, 3 at the stricter selection threshold)

| | | | | Exposure | | | | | | Outcome | | | | | | | |
|---|---|---|---|---|---|---|---|---|---|---|---|---|---|---|---|---|---|
| SNP | Chr | Position (bp) | EA/OA | $\hat{\gamma}_o$ | SE | $\hat{\gamma}_f$ | SE | $\hat{\gamma}_m$ | SE | $\hat{\beta}_o$ | SE | $\hat{\beta}_f$ | SE | $\hat{\beta}_m$ | SE | $F$ | Strict |
| rs59899263 | 3 | 129332022 | C/T | 0.028414 | 0.006198 | -0.033760 | 0.012508 | -0.021315 | 0.011624 | -0.039579 | 0.025788 | -0.007412 | 0.052263 | 0.077444 | 0.049623 | 21.017 | No |
| rs114937106 | 5 | 9786634 | T/C | 0.044947 | 0.009751 | -0.045119 | 0.019696 | -0.045355 | 0.018508 | 0.053140 | 0.041128 | -0.023136 | 0.080522 | -0.084142 | 0.078585 | 21.247 | No |
| rs17624321 | 5 | 110453076 | G/A | 0.021186 | 0.003845 | -0.018366 | 0.007739 | -0.001885 | 0.007228 | -0.018748 | 0.016235 | -0.008775 | 0.032218 | 0.050712 | 0.030396 | 30.360 | Yes |
| rs9275210 | 6 | 32657817 | T/C | 0.019647 | 0.003923 | -0.000615 | 0.007895 | -0.009356 | 0.007165 | 0.032544 | 0.016300 | -0.085949 | 0.032512 | 0.000133 | 0.029893 | 25.082 | No |
| rs76403655 | 6 | 167761959 | G/C | -0.054425 | 0.011357 | 0.041207 | 0.022128 | 0.059542 | 0.020689 | 0.024568 | 0.047617 | 0.024839 | 0.093789 | -0.077417 | 0.087228 | 22.965 | No |
| rs72699191 | 9 | 6211813 | C/T | 0.023885 | 0.005134 | -0.011741 | 0.010253 | -0.002592 | 0.009452 | 0.002956 | 0.021314 | -0.001744 | 0.042707 | -0.028996 | 0.039634 | 21.644 | No |
| rs2760206 | 10 | 9101436 | G/A | 0.022994 | 0.004040 | -0.005931 | 0.008088 | -0.023936 | 0.007333 | -0.018615 | 0.016800 | -0.013548 | 0.033636 | 0.043566 | 0.030637 | 32.394 | Yes |
| rs3758587 | 10 | 98946244 | A/G | -0.019021 | 0.004149 | 0.004953 | 0.008286 | 0.027717 | 0.007738 | -0.020089 | 0.017614 | 0.008529 | 0.034210 | 0.028072 | 0.032249 | 21.017 | No |
| rs7130588 | 11 | 76270683 | G/A | 0.017676 | 0.003837 | -0.009898 | 0.007744 | -0.004801 | 0.007181 | 0.007433 | 0.016020 | -0.000286 | 0.032082 | -0.025124 | 0.030220 | 21.222 | No |
| rs35032408 | 16 | 11215424 | G/T | -0.024726 | 0.004725 | 0.012778 | 0.009447 | 0.013551 | 0.008630 | 0.008207 | 0.019619 | -0.011155 | 0.038427 | -0.000417 | 0.035848 | 27.384 | No |
| rs4821837 | 22 | 39210829 | A/G | 0.022592 | 0.003916 | -0.011540 | 0.007852 | -0.028153 | 0.007095 | -0.020855 | 0.016302 | 0.008680 | 0.032142 | 0.021906 | 0.029365 | 33.283 | Yes |

**Table S60:** Asthma → Depressive symptoms (11 SNPs, 3 at the stricter selection threshold)

| | | | | Exposure | | | | | | Outcome | | | | | | | |
|---|---|---|---|---|---|---|---|---|---|---|---|---|---|---|---|---|---|
| SNP | Chr | Position (bp) | EA/OA | $\hat{\gamma}_o$ | SE | $\hat{\gamma}_f$ | SE | $\hat{\gamma}_m$ | SE | $\hat{\beta}_o$ | SE | $\hat{\beta}_f$ | SE | $\hat{\beta}_m$ | SE | $F$ | Strict |
| rs59899263 | 3 | 129332022 | C/T | 0.028414 | 0.006198 | -0.033760 | 0.012508 | -0.021315 | 0.011624 | -0.025742 | 0.017232 | 0.089929 | 0.034904 | -0.041182 | 0.032461 | 21.017 | No |
| rs114937106 | 5 | 9786634 | T/C | 0.044947 | 0.009751 | -0.045119 | 0.019696 | -0.045355 | 0.018508 | 0.000789 | 0.027176 | 0.017291 | 0.054978 | -0.013803 | 0.051436 | 21.247 | No |
| rs17624321 | 5 | 110453076 | G/A | 0.021186 | 0.003845 | -0.018366 | 0.007739 | -0.001885 | 0.007228 | 0.010423 | 0.010700 | 0.029606 | 0.021527 | -0.044556 | 0.020060 | 30.360 | Yes |
| rs9275210 | 6 | 32657817 | T/C | 0.019647 | 0.003923 | -0.000615 | 0.007895 | -0.009356 | 0.007165 | -0.002049 | 0.010924 | 0.023816 | 0.021955 | -0.003889 | 0.019930 | 25.082 | No |
| rs76403655 | 6 | 167761959 | G/C | -0.054425 | 0.011357 | 0.041207 | 0.022128 | 0.059542 | 0.020689 | -0.047929 | 0.031490 | 0.117709 | 0.061457 | -0.013350 | 0.057648 | 22.965 | No |
| rs72699191 | 9 | 6211813 | C/T | 0.023885 | 0.005134 | -0.011741 | 0.010253 | -0.002592 | 0.009452 | -0.008589 | 0.014250 | 0.034319 | 0.028435 | -0.024621 | 0.026233 | 21.644 | No |
| rs2760206 | 10 | 9101436 | G/A | 0.022994 | 0.004040 | -0.005931 | 0.008088 | -0.023936 | 0.007333 | -0.007195 | 0.011231 | 0.056514 | 0.022445 | -0.033781 | 0.020337 | 32.394 | Yes |
| rs3758587 | 10 | 98946244 | A/G | -0.019021 | 0.004149 | 0.004953 | 0.008286 | 0.027717 | 0.007738 | -0.024284 | 0.011543 | -0.004261 | 0.023006 | 0.055266 | 0.021491 | 21.017 | No |
| rs7130588 | 11 | 76270683 | G/A | 0.017676 | 0.003837 | -0.009898 | 0.007744 | -0.004801 | 0.007181 | -0.016924 | 0.010687 | 0.004768 | 0.021527 | 0.033709 | 0.019973 | 21.222 | No |
| rs35032408 | 16 | 11215424 | G/T | -0.024726 | 0.004725 | 0.012778 | 0.009447 | 0.013551 | 0.008630 | 0.020739 | 0.013155 | -0.035029 | 0.026220 | -0.015670 | 0.023958 | 27.384 | No |
| rs4821837 | 22 | 39210829 | A/G | 0.022592 | 0.003916 | -0.011540 | 0.007852 | -0.028153 | 0.007095 | 0.004799 | 0.010867 | 0.027391 | 0.021821 | -0.035556 | 0.019713 | 33.283 | Yes |

**Table S61:** Asthma → Diastolic blood pressure (11 SNPs, 3 at the stricter selection threshold)

| | | | | Exposure | | | | | | Outcome | | | | | | | |
|---|---|---|---|---|---|---|---|---|---|---|---|---|---|---|---|---|---|
| SNP | Chr | Position (bp) | EA/OA | $\hat{\gamma}_o$ | SE | $\hat{\gamma}_f$ | SE | $\hat{\gamma}_m$ | SE | $\hat{\beta}_o$ | SE | $\hat{\beta}_f$ | SE | $\hat{\beta}_m$ | SE | $F$ | Strict |
| rs59899263 | 3 | 129332022 | C/T | 0.028414 | 0.006198 | -0.033760 | 0.012508 | -0.021315 | 0.011624 | 0.013298 | 0.016586 | -0.025623 | 0.033875 | -0.001671 | 0.031533 | 21.017 | No |
| rs114937106 | 5 | 9786634 | T/C | 0.044947 | 0.009751 | -0.045119 | 0.019696 | -0.045355 | 0.018508 | -0.003805 | 0.026147 | 0.034312 | 0.053490 | -0.041810 | 0.050275 | 21.247 | No |
| rs17624321 | 5 | 110453076 | G/A | 0.021186 | 0.003845 | -0.018366 | 0.007739 | -0.001885 | 0.007228 | 0.004234 | 0.010314 | -0.022896 | 0.020979 | 0.009566 | 0.019628 | 30.360 | Yes |
| rs9275210 | 6 | 32657817 | T/C | 0.019647 | 0.003923 | -0.000615 | 0.007895 | -0.009356 | 0.007165 | 0.025931 | 0.010464 | -0.010904 | 0.021369 | -0.010447 | 0.019438 | 25.082 | No |
| rs76403655 | 6 | 167761959 | G/C | -0.054425 | 0.011357 | 0.041207 | 0.022128 | 0.059542 | 0.020689 | 0.000646 | 0.030437 | -0.050358 | 0.059859 | 0.057438 | 0.056021 | 22.965 | No |
| rs72699191 | 9 | 6211813 | C/T | 0.023885 | 0.005134 | -0.011741 | 0.010253 | -0.002592 | 0.009452 | -0.000089 | 0.013738 | -0.024117 | 0.027767 | 0.022240 | 0.025631 | 21.644 | No |
| rs2760206 | 10 | 9101436 | G/A | 0.022994 | 0.004040 | -0.005931 | 0.008088 | -0.023936 | 0.007333 | 0.008421 | 0.010766 | -0.013006 | 0.021864 | -0.001481 | 0.019864 | 32.394 | Yes |
| rs3758587 | 10 | 98946244 | A/G | -0.019021 | 0.004149 | 0.004953 | 0.008286 | 0.027717 | 0.007738 | -0.000177 | 0.011138 | 0.055152 | 0.022462 | -0.045014 | 0.020995 | 21.017 | No |
| rs7130588 | 11 | 76270683 | G/A | 0.017676 | 0.003837 | -0.009898 | 0.007744 | -0.004801 | 0.007181 | 0.009022 | 0.010295 | 0.013095 | 0.020998 | -0.013437 | 0.019494 | 21.222 | No |
| rs35032408 | 16 | 11215424 | G/T | -0.024726 | 0.004725 | 0.012778 | 0.009447 | 0.013551 | 0.008630 | -0.007309 | 0.012626 | 0.005410 | 0.025578 | -0.000097 | 0.023397 | 27.384 | No |
| rs4821837 | 22 | 39210829 | A/G | 0.022592 | 0.003916 | -0.011540 | 0.007852 | -0.028153 | 0.007095 | 0.009313 | 0.010442 | -0.013585 | 0.021259 | -0.003435 | 0.019265 | 33.283 | Yes |

**Table S62:** Asthma → Drinks per week (11 SNPs, 3 at the stricter selection threshold)

| | | | | Exposure | | | | | | Outcome | | | | | | | |
|---|---|---|---|---|---|---|---|---|---|---|---|---|---|---|---|---|---|
| SNP | Chr | Position (bp) | EA/OA | $\hat{\gamma}_o$ | SE | $\hat{\gamma}_f$ | SE | $\hat{\gamma}_m$ | SE | $\hat{\beta}_o$ | SE | $\hat{\beta}_f$ | SE | $\hat{\beta}_m$ | SE | $F$ | Strict |
| rs59899263 | 3 | 129332022 | C/T | 0.028414 | 0.006198 | -0.033760 | 0.012508 | -0.021315 | 0.011624 | -0.002560 | 0.029772 | 0.012280 | 0.058872 | 0.005545 | 0.054685 | 21.017 | No |
| rs114937106 | 5 | 9786634 | T/C | 0.044947 | 0.009751 | -0.045119 | 0.019696 | -0.045355 | 0.018508 | 0.002028 | 0.045861 | -0.221081 | 0.097974 | 0.192749 | 0.092657 | 21.247 | No |
| rs17624321 | 5 | 110453076 | G/A | 0.021186 | 0.003845 | -0.018366 | 0.007739 | -0.001885 | 0.007228 | 0.007496 | 0.018214 | -0.007263 | 0.036248 | 0.003537 | 0.033447 | 30.360 | Yes |
| rs9275210 | 6 | 32657817 | T/C | 0.019647 | 0.003923 | -0.000615 | 0.007895 | -0.009356 | 0.007165 | -0.000184 | 0.018454 | -0.008894 | 0.037209 | -0.003308 | 0.033791 | 25.082 | No |
| rs76403655 | 6 | 167761959 | G/C | -0.054425 | 0.011357 | 0.041207 | 0.022128 | 0.059542 | 0.020689 | -0.031297 | 0.053837 | -0.042397 | 0.110856 | 0.088195 | 0.103489 | 22.965 | No |
| rs72699191 | 9 | 6211813 | C/T | 0.023885 | 0.005134 | -0.011741 | 0.010253 | -0.002592 | 0.009452 | -0.042927 | 0.024187 | 0.054891 | 0.049178 | 0.019819 | 0.045589 | 21.644 | No |
| rs2760206 | 10 | 9101436 | G/A | 0.022994 | 0.004040 | -0.005931 | 0.008088 | -0.023936 | 0.007333 | -0.017554 | 0.019290 | 0.000896 | 0.037674 | 0.034545 | 0.033965 | 32.394 | Yes |
| rs3758587 | 10 | 98946244 | A/G | -0.019021 | 0.004149 | 0.004953 | 0.008286 | 0.027717 | 0.007738 | 0.007438 | 0.019513 | -0.049301 | 0.038699 | 0.017938 | 0.036459 | 21.017 | No |
| rs7130588 | 11 | 76270683 | G/A | 0.017676 | 0.003837 | -0.009898 | 0.007744 | -0.004801 | 0.007181 | 0.013871 | 0.018152 | 0.010062 | 0.037000 | -0.030842 | 0.034154 | 21.222 | No |
| rs35032408 | 16 | 11215424 | G/T | -0.024726 | 0.004725 | 0.012778 | 0.009447 | 0.013551 | 0.008630 | -0.016202 | 0.022516 | 0.028104 | 0.044976 | 0.017142 | 0.040868 | 27.384 | No |
| rs4821837 | 22 | 39210829 | A/G | 0.022592 | 0.003916 | -0.011540 | 0.007852 | -0.028153 | 0.007095 | 0.018288 | 0.018328 | 0.005638 | 0.036596 | -0.021738 | 0.032972 | 33.283 | Yes |

**Table S63:** Asthma → Eczema (11 SNPs, 3 at the stricter selection threshold)

| | | | | Exposure | | | | | | Outcome | | | | | | | |
| --- | --- | --- | --- | --- | --- | --- | --- | --- | --- | --- | --- | --- | --- | --- | --- | --- | --- |
| SNP | Chr | Position (bp) | EA/OA | $\hat{\gamma}_o$ | SE | $\hat{\gamma}_f$ | SE | $\hat{\gamma}_m$ | SE | $\hat{\beta}_o$ | SE | $\hat{\beta}_f$ | SE | $\hat{\beta}_m$ | SE | $F$ | Strict |
| rs59899263 | 3 | 129332022 | C/T | 0.028414 | 0.006198 | -0.033760 | 0.012508 | -0.021315 | 0.011624 | -0.001438 | 0.003082 | 0.005238 | 0.006216 | -0.001164 | 0.005768 | 21.017 | No |
| rs114937106 | 5 | 9786634 | T/C | 0.044947 | 0.009751 | -0.045119 | 0.019696 | -0.045355 | 0.018508 | -0.002786 | 0.004854 | 0.014259 | 0.009716 | -0.009137 | 0.009084 | 21.247 | No |
| rs17624321 | 5 | 110453076 | G/A | 0.021186 | 0.003845 | -0.018366 | 0.007739 | -0.001885 | 0.007228 | 0.001646 | 0.001909 | -0.004548 | 0.003836 | 0.001081 | 0.003577 | 30.360 | Yes |
| rs9275210 | 6 | 32657817 | T/C | 0.019647 | 0.003923 | -0.000615 | 0.007895 | -0.009356 | 0.007165 | -0.002081 | 0.001951 | 0.004062 | 0.003921 | -0.001270 | 0.003551 | 25.082 | No |
| rs76403655 | 6 | 167761959 | G/C | -0.054425 | 0.011357 | 0.041207 | 0.022128 | 0.059542 | 0.020689 | -0.003035 | 0.005659 | -0.011963 | 0.010946 | 0.019279 | 0.010165 | 22.965 | No |
| rs72699191 | 9 | 6211813 | C/T | 0.023885 | 0.005134 | -0.011741 | 0.010253 | -0.002592 | 0.009452 | -0.002649 | 0.002545 | -0.000005 | 0.005058 | 0.004058 | 0.004652 | 21.644 | No |
| rs2760206 | 10 | 9101436 | G/A | 0.022994 | 0.004040 | -0.005931 | 0.008088 | -0.023936 | 0.007333 | 0.000296 | 0.002006 | -0.000468 | 0.004012 | 0.000091 | 0.003629 | 32.394 | Yes |
| rs3758587 | 10 | 98946244 | A/G | -0.019021 | 0.004149 | 0.004953 | 0.008286 | 0.027717 | 0.007738 | 0.002463 | 0.002058 | -0.003390 | 0.004100 | -0.000146 | 0.003832 | 21.017 | No |
| rs7130588 | 11 | 76270683 | G/A | 0.017676 | 0.003837 | -0.009898 | 0.007744 | -0.004801 | 0.007181 | 0.000504 | 0.001906 | 0.002885 | 0.003845 | 0.001210 | 0.003561 | 21.222 | No |
| rs35032408 | 16 | 11215424 | G/T | -0.024726 | 0.004725 | 0.012778 | 0.009447 | 0.013551 | 0.008630 | -0.001787 | 0.002351 | 0.001193 | 0.004694 | -0.001086 | 0.004285 | 27.384 | No |
| rs4821837 | 22 | 39210829 | A/G | 0.022592 | 0.003916 | -0.011540 | 0.007852 | -0.028153 | 0.007095 | 0.001633 | 0.001949 | -0.002700 | 0.003898 | -0.000638 | 0.003514 | 33.283 | Yes |

**Table S64:** Asthma → Educational attainment (11 SNPs, 3 at the stricter selection threshold)

| | | | | Exposure | | | | | | Outcome | | | | | | | |
| --- | --- | --- | --- | --- | --- | --- | --- | --- | --- | --- | --- | --- | --- | --- | --- | --- | --- |
| SNP | Chr | Position (bp) | EA/OA | $\hat{\gamma}_o$ | SE | $\hat{\gamma}_f$ | SE | $\hat{\gamma}_m$ | SE | $\hat{\beta}_o$ | SE | $\hat{\beta}_f$ | SE | $\hat{\beta}_m$ | SE | $F$ | Strict |
| rs59899263 | 3 | 129332022 | C/T | 0.028414 | 0.006198 | -0.033760 | 0.012508 | -0.021315 | 0.011624 | -0.010858 | 0.015203 | -0.001081 | 0.030548 | 0.018112 | 0.028468 | 21.017 | No |
| rs114937106 | 5 | 9786634 | T/C | 0.044947 | 0.009751 | -0.045119 | 0.019696 | -0.045355 | 0.018508 | -0.009168 | 0.024019 | -0.039365 | 0.048266 | 0.064313 | 0.045505 | 21.247 | No |
| rs17624321 | 5 | 110453076 | G/A | 0.021186 | 0.003845 | -0.018366 | 0.007739 | -0.001885 | 0.007228 | -0.016838 | 0.009487 | 0.001580 | 0.018983 | 0.034479 | 0.017791 | 30.360 | Yes |
| rs9275210 | 6 | 32657817 | T/C | 0.019647 | 0.003923 | -0.000615 | 0.007895 | -0.009356 | 0.007165 | 0.009161 | 0.009530 | -0.037238 | 0.019243 | -0.000290 | 0.017570 | 25.082 | No |
| rs76403655 | 6 | 167761959 | G/C | -0.054425 | 0.011357 | 0.041207 | 0.022128 | 0.059542 | 0.020689 | 0.010316 | 0.027913 | -0.020000 | 0.054118 | -0.004557 | 0.050845 | 22.965 | No |
| rs72699191 | 9 | 6211813 | C/T | 0.023885 | 0.005134 | -0.011741 | 0.010253 | -0.002592 | 0.009452 | 0.005142 | 0.012555 | 0.001931 | 0.025044 | -0.013490 | 0.023191 | 21.644 | No |
| rs2760206 | 10 | 9101436 | G/A | 0.022994 | 0.004040 | -0.005931 | 0.008088 | -0.023936 | 0.007333 | -0.008697 | 0.009798 | 0.034633 | 0.019721 | -0.022653 | 0.017954 | 32.394 | Yes |
| rs3758587 | 10 | 98946244 | A/G | -0.019021 | 0.004149 | 0.004953 | 0.008286 | 0.027717 | 0.007738 | 0.017697 | 0.010232 | -0.015122 | 0.020379 | -0.013098 | 0.019040 | 21.017 | No |
| rs7130588 | 11 | 76270683 | G/A | 0.017676 | 0.003837 | -0.009898 | 0.007744 | -0.004801 | 0.007181 | -0.002446 | 0.009464 | -0.020300 | 0.018988 | 0.007001 | 0.017665 | 21.222 | No |
| rs35032408 | 16 | 11215424 | G/T | -0.024726 | 0.004725 | 0.012778 | 0.009447 | 0.013551 | 0.008630 | -0.012147 | 0.011523 | 0.022278 | 0.023074 | 0.014476 | 0.021157 | 27.384 | No |
| rs4821837 | 22 | 39210829 | A/G | 0.022592 | 0.003916 | -0.011540 | 0.007852 | -0.028153 | 0.007095 | -0.002887 | 0.009498 | 0.029692 | 0.019113 | -0.028773 | 0.017378 | 33.283 | Yes |

**Table S65:** Asthma → Ever smoked (11 SNPs, 3 at the stricter selection threshold)

| | | | | Exposure | | | | | | Outcome | | | | | | | |
|---|---|---|---|---|---|---|---|---|---|---|---|---|---|---|---|---|---|
| SNP | Chr | Position (bp) | EA/OA | $\hat{\gamma}_o$ | SE | $\hat{\gamma}_f$ | SE | $\hat{\gamma}_m$ | SE | $\hat{\beta}_o$ | SE | $\hat{\beta}_f$ | SE | $\hat{\beta}_m$ | SE | $F$ | Strict |
| rs59899263 | 3 | 129332022 | C/T | 0.028414 | 0.006198 | -0.033760 | 0.012508 | -0.021315 | 0.011624 | -0.000443 | 0.008162 | -0.004458 | 0.016685 | -0.000165 | 0.015534 | 21.017 | No |
| rs114937106 | 5 | 9786634 | T/C | 0.044947 | 0.009751 | -0.045119 | 0.019696 | -0.045355 | 0.018508 | 0.012970 | 0.012872 | 0.017920 | 0.026330 | -0.048487 | 0.024697 | 21.247 | No |
| rs17624321 | 5 | 110453076 | G/A | 0.021186 | 0.003845 | -0.018366 | 0.007739 | -0.001885 | 0.007228 | -0.009092 | 0.005078 | 0.018718 | 0.010327 | -0.004045 | 0.009640 | 30.360 | Yes |
| rs9275210 | 6 | 32657817 | T/C | 0.019647 | 0.003923 | -0.000615 | 0.007895 | -0.009356 | 0.007165 | -0.000774 | 0.005150 | -0.008666 | 0.010508 | 0.009389 | 0.009553 | 25.082 | No |
| rs76403655 | 6 | 167761959 | G/C | -0.054425 | 0.011357 | 0.041207 | 0.022128 | 0.059542 | 0.020689 | 0.001468 | 0.014960 | 0.020381 | 0.029532 | -0.015903 | 0.027655 | 22.965 | No |
| rs72699191 | 9 | 6211813 | C/T | 0.023885 | 0.005134 | -0.011741 | 0.010253 | -0.002592 | 0.009452 | -0.013313 | 0.006759 | 0.017934 | 0.013651 | 0.000865 | 0.012612 | 21.644 | No |
| rs2760206 | 10 | 9101436 | G/A | 0.022994 | 0.004040 | -0.005931 | 0.008088 | -0.023936 | 0.007333 | -0.000228 | 0.005303 | -0.013629 | 0.010744 | 0.011532 | 0.009756 | 32.394 | Yes |
| rs3758587 | 10 | 98946244 | A/G | -0.019021 | 0.004149 | 0.004953 | 0.008286 | 0.027717 | 0.007738 | 0.000724 | 0.005476 | -0.007742 | 0.011052 | 0.007073 | 0.010329 | 21.017 | No |
| rs7130588 | 11 | 76270683 | G/A | 0.017676 | 0.003837 | -0.009898 | 0.007744 | -0.004801 | 0.007181 | -0.005881 | 0.005064 | 0.022970 | 0.010325 | -0.007524 | 0.009582 | 21.222 | No |
| rs35032408 | 16 | 11215424 | G/T | -0.024726 | 0.004725 | 0.012778 | 0.009447 | 0.013551 | 0.008630 | 0.002642 | 0.006214 | -0.013556 | 0.012583 | 0.003978 | 0.011512 | 27.384 | No |
| rs4821837 | 22 | 39210829 | A/G | 0.022592 | 0.003916 | -0.011540 | 0.007852 | -0.028153 | 0.007095 | 0.007109 | 0.005138 | 0.003977 | 0.010427 | -0.014447 | 0.009442 | 33.283 | Yes |

**Table S66:** Asthma → Ever used cannabis (11 SNPs, 3 at the stricter selection threshold)

| | | | | Exposure | | | | | | Outcome | | | | | | | |
|---|---|---|---|---|---|---|---|---|---|---|---|---|---|---|---|---|---|
| SNP | Chr | Position (bp) | EA/OA | $\hat{\gamma}_o$ | SE | $\hat{\gamma}_f$ | SE | $\hat{\gamma}_m$ | SE | $\hat{\beta}_o$ | SE | $\hat{\beta}_f$ | SE | $\hat{\beta}_m$ | SE | $F$ | Strict |
| rs59899263 | 3 | 129332022 | C/T | 0.028414 | 0.006198 | -0.033760 | 0.012508 | -0.021315 | 0.011624 | 0.003175 | 0.011615 | -0.006223 | 0.023028 | -0.005385 | 0.021397 | 21.017 | No |
| rs114937106 | 5 | 9786634 | T/C | 0.044947 | 0.009751 | -0.045119 | 0.019696 | -0.045355 | 0.018508 | 0.012297 | 0.017877 | -0.001478 | 0.038433 | -0.013241 | 0.036358 | 21.247 | No |
| rs17624321 | 5 | 110453076 | G/A | 0.021186 | 0.003845 | -0.018366 | 0.007739 | -0.001885 | 0.007228 | 0.020908 | 0.007111 | -0.011788 | 0.014203 | -0.028823 | 0.013097 | 30.360 | Yes |
| rs9275210 | 6 | 32657817 | T/C | 0.019647 | 0.003923 | -0.000615 | 0.007895 | -0.009356 | 0.007165 | -0.003702 | 0.007194 | 0.019845 | 0.014557 | -0.014150 | 0.013231 | 25.082 | No |
| rs76403655 | 6 | 167761959 | G/C | -0.054425 | 0.011357 | 0.041207 | 0.022128 | 0.059542 | 0.020689 | -0.025172 | 0.021030 | 0.048345 | 0.043391 | -0.003312 | 0.040521 | 22.965 | No |
| rs72699191 | 9 | 6211813 | C/T | 0.023885 | 0.005134 | -0.011741 | 0.010253 | -0.002592 | 0.009452 | -0.004225 | 0.009422 | 0.027517 | 0.019236 | -0.020285 | 0.017842 | 21.644 | No |
| rs2760206 | 10 | 9101436 | G/A | 0.022994 | 0.004040 | -0.005931 | 0.008088 | -0.023936 | 0.007333 | 0.005200 | 0.007518 | -0.027052 | 0.014740 | 0.016437 | 0.013299 | 32.394 | Yes |
| rs3758587 | 10 | 98946244 | A/G | -0.019021 | 0.004149 | 0.004953 | 0.008286 | 0.027717 | 0.007738 | -0.005915 | 0.007615 | 0.009400 | 0.015168 | 0.005399 | 0.014302 | 21.017 | No |
| rs7130588 | 11 | 76270683 | G/A | 0.017676 | 0.003837 | -0.009898 | 0.007744 | -0.004801 | 0.007181 | 0.008978 | 0.007084 | -0.010492 | 0.014495 | -0.003249 | 0.013379 | 21.222 | No |
| rs35032408 | 16 | 11215424 | G/T | -0.024726 | 0.004725 | 0.012778 | 0.009447 | 0.013551 | 0.008630 | 0.002316 | 0.008778 | -0.006703 | 0.017591 | 0.001306 | 0.016001 | 27.384 | No |
| rs4821837 | 22 | 39210829 | A/G | 0.022592 | 0.003916 | -0.011540 | 0.007852 | -0.028153 | 0.007095 | 0.008451 | 0.007143 | 0.000313 | 0.014327 | -0.014155 | 0.012918 | 33.283 | Yes |

**Table S67:** Asthma $\rightarrow$ $FEV_1$ (11 SNPs, 3 at the stricter selection threshold)

| | | | | Exposure | | | | | | Outcome | | | | | | | |
|---|---|---|---|---|---|---|---|---|---|---|---|---|---|---|---|---|---|
| SNP | Chr | Position (bp) | EA/OA | $\hat{\gamma}_o$ | SE | $\hat{\gamma}_f$ | SE | $\hat{\gamma}_m$ | SE | $\hat{\beta}_o$ | SE | $\hat{\beta}_f$ | SE | $\hat{\beta}_m$ | SE | $F$ | Strict |
| rs59899263 | 3 | 129332022 | C/T | 0.028414 | 0.006198 | -0.033760 | 0.012508 | -0.021315 | 0.011624 | -0.021248 | 0.015350 | 0.037360 | 0.031044 | 0.013031 | 0.028886 | 21.017 | No |
| rs114937106 | 5 | 9786634 | T/C | 0.044947 | 0.009751 | -0.045119 | 0.019696 | -0.045355 | 0.018508 | 0.019879 | 0.024303 | -0.090647 | 0.049260 | 0.045486 | 0.046266 | 21.247 | No |
| rs17624321 | 5 | 110453076 | G/A | 0.021186 | 0.003845 | -0.018366 | 0.007739 | -0.001885 | 0.007228 | 0.011316 | 0.009602 | -0.043435 | 0.019339 | 0.013423 | 0.018046 | 30.360 | Yes |
| rs9275210 | 6 | 32657817 | T/C | 0.019647 | 0.003923 | -0.000615 | 0.007895 | -0.009356 | 0.007165 | -0.009561 | 0.009740 | 0.005752 | 0.019642 | 0.003409 | 0.017822 | 25.082 | No |
| rs76403655 | 6 | 167761959 | G/C | -0.054425 | 0.011357 | 0.041207 | 0.022128 | 0.059542 | 0.020689 | 0.002834 | 0.028278 | 0.082884 | 0.055507 | -0.065016 | 0.052119 | 22.965 | No |
| rs72699191 | 9 | 6211813 | C/T | 0.023885 | 0.005134 | -0.011741 | 0.010253 | -0.002592 | 0.009452 | -0.023991 | 0.012771 | 0.015957 | 0.025542 | 0.014320 | 0.023561 | 21.644 | No |
| rs2760206 | 10 | 9101436 | G/A | 0.022994 | 0.004040 | -0.005931 | 0.008088 | -0.023936 | 0.007333 | -0.013530 | 0.010029 | 0.020940 | 0.020114 | -0.004727 | 0.018272 | 32.394 | Yes |
| rs3758587 | 10 | 98946244 | A/G | -0.019021 | 0.004149 | 0.004953 | 0.008286 | 0.027717 | 0.007738 | -0.011419 | 0.010363 | 0.015768 | 0.020697 | 0.002718 | 0.019307 | 21.017 | No |
| rs7130588 | 11 | 76270683 | G/A | 0.017676 | 0.003837 | -0.009898 | 0.007744 | -0.004801 | 0.007181 | -0.001895 | 0.009569 | 0.000316 | 0.019311 | -0.006944 | 0.017886 | 21.222 | No |
| rs35032408 | 16 | 11215424 | G/T | -0.024726 | 0.004725 | 0.012778 | 0.009447 | 0.013551 | 0.008630 | 0.018960 | 0.011725 | -0.005646 | 0.023535 | -0.004208 | 0.021523 | 27.384 | No |
| rs4821837 | 22 | 39210829 | A/G | 0.022592 | 0.003916 | -0.011540 | 0.007852 | -0.028153 | 0.007095 | 0.005803 | 0.009722 | 0.011286 | 0.019499 | -0.028088 | 0.017639 | 33.283 | Yes |

**Table S68:** Asthma $\rightarrow$ Hay fever (11 SNPs, 3 at the stricter selection threshold)

| | | | | Exposure | | | | | | Outcome | | | | | | | |
|---|---|---|---|---|---|---|---|---|---|---|---|---|---|---|---|---|---|
| SNP | Chr | Position (bp) | EA/OA | $\hat{\gamma}_o$ | SE | $\hat{\gamma}_f$ | SE | $\hat{\gamma}_m$ | SE | $\hat{\beta}_o$ | SE | $\hat{\beta}_f$ | SE | $\hat{\beta}_m$ | SE | $F$ | Strict |
| rs59899263 | 3 | 129332022 | C/T | 0.028414 | 0.006198 | -0.033760 | 0.012508 | -0.021315 | 0.011624 | 0.001582 | 0.006698 | 0.012498 | 0.013864 | -0.017164 | 0.012935 | 21.017 | No |
| rs114937106 | 5 | 9786634 | T/C | 0.044947 | 0.009751 | -0.045119 | 0.019696 | -0.045355 | 0.018508 | 0.002642 | 0.010580 | -0.014719 | 0.021671 | 0.009124 | 0.020290 | 21.247 | No |
| rs17624321 | 5 | 110453076 | G/A | 0.021186 | 0.003845 | -0.018366 | 0.007739 | -0.001885 | 0.007228 | 0.014233 | 0.004159 | 0.000328 | 0.008600 | -0.005045 | 0.008034 | 30.360 | Yes |
| rs9275210 | 6 | 32657817 | T/C | 0.019647 | 0.003923 | -0.000615 | 0.007895 | -0.009356 | 0.007165 | 0.001983 | 0.004235 | -0.008704 | 0.008723 | 0.012401 | 0.007958 | 25.082 | No |
| rs76403655 | 6 | 167761959 | G/C | -0.054425 | 0.011357 | 0.041207 | 0.022128 | 0.059542 | 0.020689 | -0.021052 | 0.012371 | 0.070253 | 0.024536 | -0.035375 | 0.023148 | 22.965 | No |
| rs72699191 | 9 | 6211813 | C/T | 0.023885 | 0.005134 | -0.011741 | 0.010253 | -0.002592 | 0.009452 | 0.007214 | 0.005558 | 0.013097 | 0.011332 | -0.004213 | 0.010458 | 21.644 | No |
| rs2760206 | 10 | 9101436 | G/A | 0.022994 | 0.004040 | -0.005931 | 0.008088 | -0.023936 | 0.007333 | 0.006317 | 0.004366 | -0.000871 | 0.008888 | -0.004307 | 0.008079 | 32.394 | Yes |
| rs3758587 | 10 | 98946244 | A/G | -0.019021 | 0.004149 | 0.004953 | 0.008286 | 0.027717 | 0.007738 | -0.005171 | 0.004481 | -0.002432 | 0.009148 | 0.011995 | 0.008587 | 21.017 | No |
| rs7130588 | 11 | 76270683 | G/A | 0.017676 | 0.003837 | -0.009898 | 0.007744 | -0.004801 | 0.007181 | 0.011893 | 0.004151 | -0.009070 | 0.008582 | 0.008596 | 0.007977 | 21.222 | No |
| rs35032408 | 16 | 11215424 | G/T | -0.024726 | 0.004725 | 0.012778 | 0.009447 | 0.013551 | 0.008630 | -0.013088 | 0.005127 | 0.011818 | 0.010424 | -0.008064 | 0.009567 | 27.384 | No |
| rs4821837 | 22 | 39210829 | A/G | 0.022592 | 0.003916 | -0.011540 | 0.007852 | -0.028153 | 0.007095 | 0.004843 | 0.004233 | 0.010054 | 0.008667 | -0.018062 | 0.007888 | 33.283 | Yes |

**Table S69:** Asthma → HDL cholesterol (11 SNPs, 3 at the stricter selection threshold)

| | | | | Exposure | | | | | | Outcome | | | | | | | |
|---|---|---|---|---|---|---|---|---|---|---|---|---|---|---|---|---|---|
| SNP | Chr | Position (bp) | EA/OA | $\hat{\gamma}_o$ | SE | $\hat{\gamma}_f$ | SE | $\hat{\gamma}_m$ | SE | $\hat{\beta}_o$ | SE | $\hat{\beta}_f$ | SE | $\hat{\beta}_m$ | SE | $F$ | Strict |
| rs59899263 | 3 | 129332022 | C/T | 0.028414 | 0.006198 | -0.033760 | 0.012508 | -0.021315 | 0.011624 | 0.034910 | 0.017461 | -0.042721 | 0.035511 | 0.003388 | 0.033112 | 21.017 | No |
| rs114937106 | 5 | 9786634 | T/C | 0.044947 | 0.009751 | -0.045119 | 0.019696 | -0.045355 | 0.018508 | 0.027881 | 0.027519 | -0.076528 | 0.056239 | 0.038517 | 0.052588 | 21.247 | No |
| rs17624321 | 5 | 110453076 | G/A | 0.021186 | 0.003845 | -0.018366 | 0.007739 | -0.001885 | 0.007228 | 0.004151 | 0.010845 | -0.006076 | 0.022021 | 0.000517 | 0.020649 | 30.360 | Yes |
| rs9275210 | 6 | 32657817 | T/C | 0.019647 | 0.003923 | -0.000615 | 0.007895 | -0.009356 | 0.007165 | 0.015719 | 0.010995 | 0.017048 | 0.022296 | -0.013530 | 0.020284 | 25.082 | No |
| rs76403655 | 6 | 167761959 | G/C | -0.054425 | 0.011357 | 0.041207 | 0.022128 | 0.059542 | 0.020689 | 0.043841 | 0.031857 | 0.019792 | 0.063348 | -0.075470 | 0.059205 | 22.965 | No |
| rs72699191 | 9 | 6211813 | C/T | 0.023885 | 0.005134 | -0.011741 | 0.010253 | -0.002592 | 0.009452 | -0.010223 | 0.014418 | 0.024558 | 0.029177 | 0.000878 | 0.026911 | 21.644 | No |
| rs2760206 | 10 | 9101436 | G/A | 0.022994 | 0.004040 | -0.005931 | 0.008088 | -0.023936 | 0.007333 | 0.006589 | 0.011295 | -0.010045 | 0.022943 | -0.002350 | 0.020907 | 32.394 | Yes |
| rs3758587 | 10 | 98946244 | A/G | -0.019021 | 0.004149 | 0.004953 | 0.008286 | 0.027717 | 0.007738 | -0.004164 | 0.011686 | 0.014761 | 0.023542 | -0.012122 | 0.022039 | 21.017 | No |
| rs7130588 | 11 | 76270683 | G/A | 0.017676 | 0.003837 | -0.009898 | 0.007744 | -0.004801 | 0.007181 | -0.000877 | 0.010822 | 0.027513 | 0.021961 | -0.007353 | 0.020411 | 21.222 | No |
| rs35032408 | 16 | 11215424 | G/T | -0.024726 | 0.004725 | 0.012778 | 0.009447 | 0.013551 | 0.008630 | -0.023023 | 0.013251 | 0.053808 | 0.026787 | -0.011524 | 0.024653 | 27.384 | No |
| rs4821837 | 22 | 39210829 | A/G | 0.022592 | 0.003916 | -0.011540 | 0.007852 | -0.028153 | 0.007095 | 0.019205 | 0.010953 | 0.013137 | 0.022304 | -0.039800 | 0.020177 | 33.283 | Yes |

**Table S70:** Asthma → Height (11 SNPs, 3 at the stricter selection threshold)

| | | | | Exposure | | | | | | Outcome | | | | | | | |
|---|---|---|---|---|---|---|---|---|---|---|---|---|---|---|---|---|---|
| SNP | Chr | Position (bp) | EA/OA | $\hat{\gamma}_o$ | SE | $\hat{\gamma}_f$ | SE | $\hat{\gamma}_m$ | SE | $\hat{\beta}_o$ | SE | $\hat{\beta}_f$ | SE | $\hat{\beta}_m$ | SE | $F$ | Strict |
| rs59899263 | 3 | 129332022 | C/T | 0.028414 | 0.006198 | -0.033760 | 0.012508 | -0.021315 | 0.011624 | -0.006921 | 0.013725 | 0.005061 | 0.027256 | 0.023697 | 0.025480 | 21.017 | No |
| rs114937106 | 5 | 9786634 | T/C | 0.044947 | 0.009751 | -0.045119 | 0.019696 | -0.045355 | 0.018508 | 0.025242 | 0.021758 | -0.008893 | 0.043149 | -0.016084 | 0.040843 | 21.247 | No |
| rs17624321 | 5 | 110453076 | G/A | 0.021186 | 0.003845 | -0.018366 | 0.007739 | -0.001885 | 0.007228 | -0.003228 | 0.008595 | 0.030448 | 0.017015 | -0.012200 | 0.015971 | 30.360 | Yes |
| rs9275210 | 6 | 32657817 | T/C | 0.019647 | 0.003923 | -0.000615 | 0.007895 | -0.009356 | 0.007165 | -0.002838 | 0.008570 | -0.021659 | 0.017157 | -0.026194 | 0.015731 | 25.082 | No |
| rs76403655 | 6 | 167761959 | G/C | -0.054425 | 0.011357 | 0.041207 | 0.022128 | 0.059542 | 0.020689 | 0.021527 | 0.025227 | -0.033811 | 0.048525 | -0.017048 | 0.045780 | 22.965 | No |
| rs72699191 | 9 | 6211813 | C/T | 0.023885 | 0.005134 | -0.011741 | 0.010253 | -0.002592 | 0.009452 | 0.005817 | 0.011324 | 0.041098 | 0.022327 | -0.038156 | 0.020746 | 21.644 | No |
| rs2760206 | 10 | 9101436 | G/A | 0.022994 | 0.004040 | -0.005931 | 0.008088 | -0.023936 | 0.007333 | -0.006300 | 0.008812 | -0.011342 | 0.017571 | 0.018420 | 0.016041 | 32.394 | Yes |
| rs3758587 | 10 | 98946244 | A/G | -0.019021 | 0.004149 | 0.004953 | 0.008286 | 0.027717 | 0.007738 | 0.015372 | 0.009257 | -0.023354 | 0.018298 | -0.003846 | 0.017108 | 21.017 | No |
| rs7130588 | 11 | 76270683 | G/A | 0.017676 | 0.003837 | -0.009898 | 0.007744 | -0.004801 | 0.007181 | -0.007012 | 0.008558 | -0.005538 | 0.017015 | 0.030687 | 0.015864 | 21.222 | No |
| rs35032408 | 16 | 11215424 | G/T | -0.024726 | 0.004725 | 0.012778 | 0.009447 | 0.013551 | 0.008630 | -0.021714 | 0.010384 | 0.022646 | 0.020630 | 0.028585 | 0.018944 | 27.384 | No |
| rs4821837 | 22 | 39210829 | A/G | 0.022592 | 0.003916 | -0.011540 | 0.007852 | -0.028153 | 0.007095 | -0.002268 | 0.008530 | 0.008561 | 0.017004 | -0.009651 | 0.015533 | 33.283 | Yes |

**Table S71:** Asthma $\rightarrow$ Hourly income (11 SNPs, 3 at the stricter selection threshold)

| | | | | Exposure | | | | | | Outcome | | | | | | | |
|---|---|---|---|---|---|---|---|---|---|---|---|---|---|---|---|---|---|
| SNP | Chr | Position (bp) | EA/OA | $\hat{\gamma}_o$ | SE | $\hat{\gamma}_f$ | SE | $\hat{\gamma}_m$ | SE | $\hat{\beta}_o$ | SE | $\hat{\beta}_f$ | SE | $\hat{\beta}_m$ | SE | $F$ | Strict |
| rs59899263 | 3 | 129332022 | C/T | 0.028414 | 0.006198 | -0.033760 | 0.012508 | -0.021315 | 0.011624 | -0.023541 | 0.020180 | 0.001275 | 0.037275 | 0.033035 | 0.034121 | 21.017 | No |
| rs114937106 | 5 | 9786634 | T/C | 0.044947 | 0.009751 | -0.045119 | 0.019696 | -0.045355 | 0.018508 | 0.031078 | 0.031907 | -0.036758 | 0.058854 | -0.025504 | 0.054675 | 21.247 | No |
| rs17624321 | 5 | 110453076 | G/A | 0.021186 | 0.003845 | -0.018366 | 0.007739 | -0.001885 | 0.007228 | 0.001245 | 0.012456 | -0.045691 | 0.023035 | 0.049052 | 0.021232 | 30.360 | Yes |
| rs9275210 | 6 | 32657817 | T/C | 0.019647 | 0.003923 | -0.000615 | 0.007895 | -0.009356 | 0.007165 | 0.009227 | 0.012664 | -0.032691 | 0.023623 | 0.002736 | 0.021089 | 25.082 | No |
| rs76403655 | 6 | 167761959 | G/C | -0.054425 | 0.011357 | 0.041207 | 0.022128 | 0.059542 | 0.020689 | 0.064666 | 0.036737 | -0.112505 | 0.065610 | 0.010647 | 0.060698 | 22.965 | No |
| rs72699191 | 9 | 6211813 | C/T | 0.023885 | 0.005134 | -0.011741 | 0.010253 | -0.002592 | 0.009452 | 0.005670 | 0.016581 | 0.013756 | 0.030481 | -0.042260 | 0.027724 | 21.644 | No |
| rs2760206 | 10 | 9101436 | G/A | 0.022994 | 0.004040 | -0.005931 | 0.008088 | -0.023936 | 0.007333 | -0.009870 | 0.013015 | -0.017931 | 0.024139 | 0.033353 | 0.021532 | 32.394 | Yes |
| rs3758587 | 10 | 98946244 | A/G | -0.019021 | 0.004149 | 0.004953 | 0.008286 | 0.027717 | 0.007738 | 0.021800 | 0.013482 | 0.007257 | 0.024700 | -0.043128 | 0.022801 | 21.017 | No |
| rs7130588 | 11 | 76270683 | G/A | 0.017676 | 0.003837 | -0.009898 | 0.007744 | -0.004801 | 0.007181 | 0.017148 | 0.012394 | 0.009444 | 0.022985 | -0.051021 | 0.020987 | 21.222 | No |
| rs35032408 | 16 | 11215424 | G/T | -0.024726 | 0.004725 | 0.012778 | 0.009447 | 0.013551 | 0.008630 | -0.013090 | 0.015225 | 0.019990 | 0.028030 | 0.007096 | 0.025196 | 27.384 | No |
| rs4821837 | 22 | 39210829 | A/G | 0.022592 | 0.003916 | -0.011540 | 0.007852 | -0.028153 | 0.007095 | 0.003681 | 0.012633 | -0.004141 | 0.023379 | -0.009124 | 0.020781 | 33.283 | Yes |

**Table S72:** Asthma $\rightarrow$ Household income (11 SNPs, 3 at the stricter selection threshold)

| | | | | Exposure | | | | | | Outcome | | | | | | | |
|---|---|---|---|---|---|---|---|---|---|---|---|---|---|---|---|---|---|
| SNP | Chr | Position (bp) | EA/OA | $\hat{\gamma}_o$ | SE | $\hat{\gamma}_f$ | SE | $\hat{\gamma}_m$ | SE | $\hat{\beta}_o$ | SE | $\hat{\beta}_f$ | SE | $\hat{\beta}_m$ | SE | $F$ | Strict |
| rs59899263 | 3 | 129332022 | C/T | 0.028414 | 0.006198 | -0.033760 | 0.012508 | -0.021315 | 0.011624 | 0.003226 | 0.016384 | -0.023129 | 0.032596 | 0.004720 | 0.030214 | 21.017 | No |
| rs114937106 | 5 | 9786634 | T/C | 0.044947 | 0.009751 | -0.045119 | 0.019696 | -0.045355 | 0.018508 | 0.014802 | 0.025654 | -0.049082 | 0.051186 | 0.020027 | 0.048079 | 21.247 | No |
| rs17624321 | 5 | 110453076 | G/A | 0.021186 | 0.003845 | -0.018366 | 0.007739 | -0.001885 | 0.007228 | -0.015842 | 0.010134 | -0.049591 | 0.020157 | 0.075745 | 0.018758 | 30.360 | Yes |
| rs9275210 | 6 | 32657817 | T/C | 0.019647 | 0.003923 | -0.000615 | 0.007895 | -0.009356 | 0.007165 | 0.001637 | 0.010271 | -0.021620 | 0.020448 | 0.001138 | 0.018505 | 25.082 | No |
| rs76403655 | 6 | 167761959 | G/C | -0.054425 | 0.011357 | 0.041207 | 0.022128 | 0.059542 | 0.020689 | 0.011233 | 0.029557 | -0.050987 | 0.056729 | 0.030472 | 0.052748 | 22.965 | No |
| rs72699191 | 9 | 6211813 | C/T | 0.023885 | 0.005134 | -0.011741 | 0.010253 | -0.002592 | 0.009452 | -0.012676 | 0.013503 | -0.003156 | 0.026496 | 0.016549 | 0.024404 | 21.644 | No |
| rs2760206 | 10 | 9101436 | G/A | 0.022994 | 0.004040 | -0.005931 | 0.008088 | -0.023936 | 0.007333 | -0.004095 | 0.010570 | -0.004210 | 0.020933 | 0.016708 | 0.018943 | 32.394 | Yes |
| rs3758587 | 10 | 98946244 | A/G | -0.019021 | 0.004149 | 0.004953 | 0.008286 | 0.027717 | 0.007738 | 0.012296 | 0.010919 | 0.003013 | 0.021566 | -0.027147 | 0.020052 | 21.017 | No |
| rs7130588 | 11 | 76270683 | G/A | 0.017676 | 0.003837 | -0.009898 | 0.007744 | -0.004801 | 0.007181 | 0.001506 | 0.010090 | 0.001938 | 0.020096 | -0.018104 | 0.018609 | 21.222 | No |
| rs35032408 | 16 | 11215424 | G/T | -0.024726 | 0.004725 | 0.012778 | 0.009447 | 0.013551 | 0.008630 | -0.035661 | 0.012382 | 0.029905 | 0.024434 | 0.057616 | 0.022338 | 27.384 | No |
| rs4821837 | 22 | 39210829 | A/G | 0.022592 | 0.003916 | -0.011540 | 0.007852 | -0.028153 | 0.007095 | -0.006610 | 0.010233 | -0.016442 | 0.020313 | 0.024163 | 0.018341 | 33.283 | Yes |

**Table S73:** Asthma $\rightarrow$ Migraine (11 SNPs, 3 at the stricter selection threshold)

| | | | | Exposure | | | | | | Outcome | | | | | | | |
|---|---|---|---|---|---|---|---|---|---|---|---|---|---|---|---|---|---|
| SNP | Chr | Position (bp) | EA/OA | $\hat{\gamma}_o$ | SE | $\hat{\gamma}_f$ | SE | $\hat{\gamma}_m$ | SE | $\hat{\beta}_o$ | SE | $\hat{\beta}_f$ | SE | $\hat{\beta}_m$ | SE | $F$ | Strict |
| rs59899263 | 3 | 129332022 | C/T | 0.028414 | 0.006198 | -0.033760 | 0.012508 | -0.021315 | 0.011624 | -0.004372 | 0.005324 | -0.005098 | 0.010746 | 0.017364 | 0.009992 | 21.017 | No |
| rs114937106 | 5 | 9786634 | T/C | 0.044947 | 0.009751 | -0.045119 | 0.019696 | -0.045355 | 0.018508 | -0.003768 | 0.008337 | 0.009064 | 0.017001 | 0.000329 | 0.016049 | 21.247 | No |
| rs17624321 | 5 | 110453076 | G/A | 0.021186 | 0.003845 | -0.018366 | 0.007739 | -0.001885 | 0.007228 | 0.000382 | 0.003301 | -0.000472 | 0.006638 | -0.001463 | 0.006199 | 30.360 | Yes |
| rs9275210 | 6 | 32657817 | T/C | 0.019647 | 0.003923 | -0.000615 | 0.007895 | -0.009356 | 0.007165 | -0.000351 | 0.003372 | 0.001294 | 0.006777 | -0.002047 | 0.006145 | 25.082 | No |
| rs76403655 | 6 | 167761959 | G/C | -0.054425 | 0.011357 | 0.041207 | 0.022128 | 0.059542 | 0.020689 | 0.003224 | 0.009794 | 0.017473 | 0.019123 | -0.018014 | 0.017876 | 22.965 | No |
| rs72699191 | 9 | 6211813 | C/T | 0.023885 | 0.005134 | -0.011741 | 0.010253 | -0.002592 | 0.009452 | 0.002547 | 0.004411 | 0.000359 | 0.008823 | -0.003275 | 0.008127 | 21.644 | No |
| rs2760206 | 10 | 9101436 | G/A | 0.022994 | 0.004040 | -0.005931 | 0.008088 | -0.023936 | 0.007333 | -0.001325 | 0.003467 | 0.009668 | 0.006935 | -0.010171 | 0.006287 | 32.394 | Yes |
| rs3758587 | 10 | 98946244 | A/G | -0.019021 | 0.004149 | 0.004953 | 0.008286 | 0.027717 | 0.007738 | -0.004281 | 0.003559 | 0.007953 | 0.007099 | 0.000607 | 0.006630 | 21.017 | No |
| rs7130588 | 11 | 76270683 | G/A | 0.017676 | 0.003837 | -0.009898 | 0.007744 | -0.004801 | 0.007181 | 0.002063 | 0.003287 | -0.009671 | 0.006636 | 0.004274 | 0.006146 | 21.222 | No |
| rs35032408 | 16 | 11215424 | G/T | -0.024726 | 0.004725 | 0.012778 | 0.009447 | 0.013551 | 0.008630 | -0.002780 | 0.004060 | -0.006858 | 0.008127 | 0.007738 | 0.007412 | 27.384 | No |
| rs4821837 | 22 | 39210829 | A/G | 0.022592 | 0.003916 | -0.011540 | 0.007852 | -0.028153 | 0.007095 | 0.001841 | 0.003366 | -0.001427 | 0.006745 | -0.001300 | 0.006090 | 33.283 | Yes |

**Table S74:** Asthma $\rightarrow$ Morningness (11 SNPs, 3 at the stricter selection threshold)

| | | | | Exposure | | | | | | Outcome | | | | | | | |
|---|---|---|---|---|---|---|---|---|---|---|---|---|---|---|---|---|---|
| SNP | Chr | Position (bp) | EA/OA | $\hat{\gamma}_o$ | SE | $\hat{\gamma}_f$ | SE | $\hat{\gamma}_m$ | SE | $\hat{\beta}_o$ | SE | $\hat{\beta}_f$ | SE | $\hat{\beta}_m$ | SE | $F$ | Strict |
| rs59899263 | 3 | 129332022 | C/T | 0.028414 | 0.006198 | -0.033760 | 0.012508 | -0.021315 | 0.011624 | -0.015520 | 0.016713 | 0.030898 | 0.033830 | -0.013092 | 0.031454 | 21.017 | No |
| rs114937106 | 5 | 9786634 | T/C | 0.044947 | 0.009751 | -0.045119 | 0.019696 | -0.045355 | 0.018508 | 0.020003 | 0.026353 | 0.022029 | 0.053382 | -0.064960 | 0.050099 | 21.247 | No |
| rs17624321 | 5 | 110453076 | G/A | 0.021186 | 0.003845 | -0.018366 | 0.007739 | -0.001885 | 0.007228 | -0.003058 | 0.010385 | -0.005428 | 0.020943 | 0.000455 | 0.019538 | 30.360 | Yes |
| rs9275210 | 6 | 32657817 | T/C | 0.019647 | 0.003923 | -0.000615 | 0.007895 | -0.009356 | 0.007165 | 0.011209 | 0.010574 | -0.005435 | 0.021352 | -0.017562 | 0.019382 | 25.082 | No |
| rs76403655 | 6 | 167761959 | G/C | -0.054425 | 0.011357 | 0.041207 | 0.022128 | 0.059542 | 0.020689 | -0.028557 | 0.030608 | 0.095728 | 0.059973 | -0.034038 | 0.056122 | 22.965 | No |
| rs72699191 | 9 | 6211813 | C/T | 0.023885 | 0.005134 | -0.011741 | 0.010253 | -0.002592 | 0.009452 | 0.001935 | 0.013857 | -0.015711 | 0.027706 | 0.008860 | 0.025556 | 21.644 | No |
| rs2760206 | 10 | 9101436 | G/A | 0.022994 | 0.004040 | -0.005931 | 0.008088 | -0.023936 | 0.007333 | 0.006298 | 0.010891 | 0.007299 | 0.021812 | -0.022299 | 0.019781 | 32.394 | Yes |
| rs3758587 | 10 | 98946244 | A/G | -0.019021 | 0.004149 | 0.004953 | 0.008286 | 0.027717 | 0.007738 | -0.005775 | 0.011203 | 0.010390 | 0.022418 | -0.001149 | 0.020936 | 21.017 | No |
| rs7130588 | 11 | 76270683 | G/A | 0.017676 | 0.003837 | -0.009898 | 0.007744 | -0.004801 | 0.007181 | 0.004707 | 0.010360 | 0.012263 | 0.020946 | -0.027441 | 0.019418 | 21.222 | No |
| rs35032408 | 16 | 11215424 | G/T | -0.024726 | 0.004725 | 0.012778 | 0.009447 | 0.013551 | 0.008630 | -0.006860 | 0.012743 | 0.011038 | 0.025560 | 0.012520 | 0.023354 | 27.384 | No |
| rs4821837 | 22 | 39210829 | A/G | 0.022592 | 0.003916 | -0.011540 | 0.007852 | -0.028153 | 0.007095 | 0.003924 | 0.010545 | -0.017675 | 0.021175 | 0.004955 | 0.019146 | 33.283 | Yes |

**Table S75:** Asthma $\rightarrow$ Myopia (11 SNPs, 3 at the stricter selection threshold)

| | | | | Exposure | | | | | | Outcome | | | | | | | |
|---|---|---|---|---|---|---|---|---|---|---|---|---|---|---|---|---|---|
| SNP | Chr | Position (bp) | EA/OA | $\hat{\gamma}_o$ | SE | $\hat{\gamma}_f$ | SE | $\hat{\gamma}_m$ | SE | $\hat{\beta}_o$ | SE | $\hat{\beta}_f$ | SE | $\hat{\beta}_m$ | SE | $F$ | Strict |
| rs59899263 | 3 | 129332022 | C/T | 0.028414 | 0.006198 | -0.033760 | 0.012508 | -0.021315 | 0.011624 | -0.002935 | 0.012469 | -0.005711 | 0.022360 | 0.000238 | 0.020416 | 21.017 | No |
| rs114937106 | 5 | 9786634 | T/C | 0.044947 | 0.009751 | -0.045119 | 0.019696 | -0.045355 | 0.018508 | -0.014699 | 0.019537 | 0.019743 | 0.034403 | 0.025682 | 0.031912 | 21.247 | No |
| rs17624321 | 5 | 110453076 | G/A | 0.021186 | 0.003845 | -0.018366 | 0.007739 | -0.001885 | 0.007228 | -0.001571 | 0.007702 | -0.004613 | 0.013711 | 0.010353 | 0.012589 | 30.360 | Yes |
| rs9275210 | 6 | 32657817 | T/C | 0.019647 | 0.003923 | -0.000615 | 0.007895 | -0.009356 | 0.007165 | 0.009108 | 0.007907 | -0.018229 | 0.013987 | -0.007060 | 0.012495 | 25.082 | No |
| rs76403655 | 6 | 167761959 | G/C | -0.054425 | 0.011357 | 0.041207 | 0.022128 | 0.059542 | 0.020689 | -0.027667 | 0.022888 | 0.018532 | 0.039317 | 0.039947 | 0.036751 | 22.965 | No |
| rs72699191 | 9 | 6211813 | C/T | 0.023885 | 0.005134 | -0.011741 | 0.010253 | -0.002592 | 0.009452 | -0.006766 | 0.010243 | -0.012850 | 0.018278 | 0.027201 | 0.016532 | 21.644 | No |
| rs2760206 | 10 | 9101436 | G/A | 0.022994 | 0.004040 | -0.005931 | 0.008088 | -0.023936 | 0.007333 | 0.007630 | 0.008119 | -0.004544 | 0.014491 | -0.008674 | 0.012827 | 32.394 | Yes |
| rs3758587 | 10 | 98946244 | A/G | -0.019021 | 0.004149 | 0.004953 | 0.008286 | 0.027717 | 0.007738 | -0.003117 | 0.008381 | -0.002826 | 0.014562 | 0.008909 | 0.013588 | 21.017 | No |
| rs7130588 | 11 | 76270683 | G/A | 0.017676 | 0.003837 | -0.009898 | 0.007744 | -0.004801 | 0.007181 | -0.000153 | 0.007659 | -0.001843 | 0.013675 | -0.000174 | 0.012425 | 21.222 | No |
| rs35032408 | 16 | 11215424 | G/T | -0.024726 | 0.004725 | 0.012778 | 0.009447 | 0.013551 | 0.008630 | -0.003535 | 0.009434 | 0.007250 | 0.016755 | -0.002473 | 0.015116 | 27.384 | No |
| rs4821837 | 22 | 39210829 | A/G | 0.022592 | 0.003916 | -0.011540 | 0.007852 | -0.028153 | 0.007095 | -0.000119 | 0.007829 | 0.006165 | 0.013807 | -0.007497 | 0.012218 | 33.283 | Yes |

**Table S76:** Asthma $\rightarrow$ Neuroticism (11 SNPs, 3 at the stricter selection threshold)

| | | | | Exposure | | | | | | Outcome | | | | | | | |
|---|---|---|---|---|---|---|---|---|---|---|---|---|---|---|---|---|---|
| SNP | Chr | Position (bp) | EA/OA | $\hat{\gamma}_o$ | SE | $\hat{\gamma}_f$ | SE | $\hat{\gamma}_m$ | SE | $\hat{\beta}_o$ | SE | $\hat{\beta}_f$ | SE | $\hat{\beta}_m$ | SE | $F$ | Strict |
| rs59899263 | 3 | 129332022 | C/T | 0.028414 | 0.006198 | -0.033760 | 0.012508 | -0.021315 | 0.011624 | 0.011315 | 0.018496 | -0.005669 | 0.036925 | -0.025128 | 0.034254 | 21.017 | No |
| rs114937106 | 5 | 9786634 | T/C | 0.044947 | 0.009751 | -0.045119 | 0.019696 | -0.045355 | 0.018508 | 0.019067 | 0.029012 | 0.006832 | 0.057989 | -0.045925 | 0.054243 | 21.247 | No |
| rs17624321 | 5 | 110453076 | G/A | 0.021186 | 0.003845 | -0.018366 | 0.007739 | -0.001885 | 0.007228 | -0.001582 | 0.011486 | 0.016210 | 0.022738 | -0.011164 | 0.021180 | 30.360 | Yes |
| rs9275210 | 6 | 32657817 | T/C | 0.019647 | 0.003923 | -0.000615 | 0.007895 | -0.009356 | 0.007165 | -0.005352 | 0.011689 | 0.005453 | 0.023308 | 0.022263 | 0.021101 | 25.082 | No |
| rs76403655 | 6 | 167761959 | G/C | -0.054425 | 0.011357 | 0.041207 | 0.022128 | 0.059542 | 0.020689 | -0.018039 | 0.033337 | 0.087902 | 0.064592 | -0.042181 | 0.061033 | 22.965 | No |
| rs72699191 | 9 | 6211813 | C/T | 0.023885 | 0.005134 | -0.011741 | 0.010253 | -0.002592 | 0.009452 | -0.025727 | 0.015250 | 0.037855 | 0.030210 | 0.006259 | 0.027783 | 21.644 | No |
| rs2760206 | 10 | 9101436 | G/A | 0.022994 | 0.004040 | -0.005931 | 0.008088 | -0.023936 | 0.007333 | 0.013115 | 0.012014 | 0.018694 | 0.023796 | -0.042140 | 0.021556 | 32.394 | Yes |
| rs3758587 | 10 | 98946244 | A/G | -0.019021 | 0.004149 | 0.004953 | 0.008286 | 0.027717 | 0.007738 | -0.019492 | 0.012377 | -0.004399 | 0.024430 | 0.039396 | 0.022737 | 21.017 | No |
| rs7130588 | 11 | 76270683 | G/A | 0.017676 | 0.003837 | -0.009898 | 0.007744 | -0.004801 | 0.007181 | -0.022849 | 0.011438 | 0.036010 | 0.022909 | 0.016473 | 0.021192 | 21.222 | No |
| rs35032408 | 16 | 11215424 | G/T | -0.024726 | 0.004725 | 0.012778 | 0.009447 | 0.013551 | 0.008630 | 0.001505 | 0.014075 | -0.041604 | 0.027729 | 0.037573 | 0.025224 | 27.384 | No |
| rs4821837 | 22 | 39210829 | A/G | 0.022592 | 0.003916 | -0.011540 | 0.007852 | -0.028153 | 0.007095 | 0.015071 | 0.011651 | -0.002447 | 0.023130 | -0.029998 | 0.020847 | 33.283 | Yes |

**Table S77:** Asthma $\rightarrow$ Non-HDL cholesterol (11 SNPs, 3 at the stricter selection threshold)

| | | | | Exposure | | | | | | Outcome | | | | | | | |
|---|---|---|---|---|---|---|---|---|---|---|---|---|---|---|---|---|---|
| SNP | Chr | Position (bp) | EA/OA | $\hat{\gamma}_o$ | SE | $\hat{\gamma}_f$ | SE | $\hat{\gamma}_m$ | SE | $\hat{\beta}_o$ | SE | $\hat{\beta}_f$ | SE | $\hat{\beta}_m$ | SE | $F$ | Strict |
| rs59899263 | 3 | 129332022 | C/T | 0.028414 | 0.006198 | -0.033760 | 0.012508 | -0.021315 | 0.011624 | -0.003359 | 0.016873 | 0.026227 | 0.034308 | -0.014969 | 0.031967 | 21.017 | No |
| rs114937106 | 5 | 9786634 | T/C | 0.044947 | 0.009751 | -0.045119 | 0.019696 | -0.045355 | 0.018508 | -0.050891 | 0.026594 | 0.104023 | 0.054317 | -0.005146 | 0.051075 | 21.247 | No |
| rs17624321 | 5 | 110453076 | G/A | 0.021186 | 0.003845 | -0.018366 | 0.007739 | -0.001885 | 0.007228 | 0.002641 | 0.010490 | -0.009180 | 0.021260 | 0.000419 | 0.019905 | 30.360 | Yes |
| rs9275210 | 6 | 32657817 | T/C | 0.019647 | 0.003923 | -0.000615 | 0.007895 | -0.009356 | 0.007165 | 0.010232 | 0.010649 | -0.025351 | 0.021614 | 0.005559 | 0.019671 | 25.082 | No |
| rs76403655 | 6 | 167761959 | G/C | -0.054425 | 0.011357 | 0.041207 | 0.022128 | 0.059542 | 0.020689 | -0.015914 | 0.030919 | 0.074412 | 0.060819 | -0.049473 | 0.056877 | 22.965 | No |
| rs72699191 | 9 | 6211813 | C/T | 0.023885 | 0.005134 | -0.011741 | 0.010253 | -0.002592 | 0.009452 | -0.004240 | 0.013970 | -0.029735 | 0.028179 | 0.033634 | 0.026014 | 21.644 | No |
| rs2760206 | 10 | 9101436 | G/A | 0.022994 | 0.004040 | -0.005931 | 0.008088 | -0.023936 | 0.007333 | 0.005603 | 0.010944 | 0.004552 | 0.022183 | -0.006905 | 0.020180 | 32.394 | Yes |
| rs3758587 | 10 | 98946244 | A/G | -0.019021 | 0.004149 | 0.004953 | 0.008286 | 0.027717 | 0.007738 | -0.004097 | 0.011321 | 0.013822 | 0.022777 | -0.009795 | 0.021320 | 21.017 | No |
| rs7130588 | 11 | 76270683 | G/A | 0.017676 | 0.003837 | -0.009898 | 0.007744 | -0.004801 | 0.007181 | 0.006987 | 0.010479 | -0.007964 | 0.021246 | -0.007025 | 0.019724 | 21.222 | No |
| rs35032408 | 16 | 11215424 | G/T | -0.024726 | 0.004725 | 0.012778 | 0.009447 | 0.013551 | 0.008630 | -0.010507 | 0.012836 | 0.020931 | 0.025898 | 0.001540 | 0.023729 | 27.384 | No |
| rs4821837 | 22 | 39210829 | A/G | 0.022592 | 0.003916 | -0.011540 | 0.007852 | -0.028153 | 0.007095 | 0.005431 | 0.010608 | -0.023577 | 0.021518 | 0.015938 | 0.019494 | 33.283 | Yes |

**Table S78:** Asthma $\rightarrow$ Number of children (11 SNPs, 3 at the stricter selection threshold)

| | | | | Exposure | | | | | | Outcome | | | | | | | |
|---|---|---|---|---|---|---|---|---|---|---|---|---|---|---|---|---|---|
| SNP | Chr | Position (bp) | EA/OA | $\hat{\gamma}_o$ | SE | $\hat{\gamma}_f$ | SE | $\hat{\gamma}_m$ | SE | $\hat{\beta}_o$ | SE | $\hat{\beta}_f$ | SE | $\hat{\beta}_m$ | SE | $F$ | Strict |
| rs59899263 | 3 | 129332022 | C/T | 0.028414 | 0.006198 | -0.033760 | 0.012508 | -0.021315 | 0.011624 | -0.007989 | 0.016549 | 0.021440 | 0.033525 | 0.008700 | 0.031171 | 21.017 | No |
| rs114937106 | 5 | 9786634 | T/C | 0.044947 | 0.009751 | -0.045119 | 0.019696 | -0.045355 | 0.018508 | -0.005240 | 0.026132 | 0.033853 | 0.052905 | -0.025536 | 0.049638 | 21.247 | No |
| rs17624321 | 5 | 110453076 | G/A | 0.021186 | 0.003845 | -0.018366 | 0.007739 | -0.001885 | 0.007228 | 0.010874 | 0.010285 | -0.006580 | 0.020769 | -0.021146 | 0.019369 | 30.360 | Yes |
| rs9275210 | 6 | 32657817 | T/C | 0.019647 | 0.003923 | -0.000615 | 0.007895 | -0.009356 | 0.007165 | -0.006101 | 0.010463 | 0.028863 | 0.021160 | -0.014309 | 0.019214 | 25.082 | No |
| rs76403655 | 6 | 167761959 | G/C | -0.054425 | 0.011357 | 0.041207 | 0.022128 | 0.059542 | 0.020689 | -0.009758 | 0.030279 | -0.031137 | 0.059502 | 0.039309 | 0.055680 | 22.965 | No |
| rs72699191 | 9 | 6211813 | C/T | 0.023885 | 0.005134 | -0.011741 | 0.010253 | -0.002592 | 0.009452 | -0.011486 | 0.013714 | 0.004024 | 0.027452 | 0.026025 | 0.025329 | 21.644 | No |
| rs2760206 | 10 | 9101436 | G/A | 0.022994 | 0.004040 | -0.005931 | 0.008088 | -0.023936 | 0.007333 | -0.007519 | 0.010774 | -0.003974 | 0.021608 | 0.021587 | 0.019605 | 32.394 | Yes |
| rs3758587 | 10 | 98946244 | A/G | -0.019021 | 0.004149 | 0.004953 | 0.008286 | 0.027717 | 0.007738 | -0.011807 | 0.011091 | -0.026068 | 0.022237 | 0.043196 | 0.020773 | 21.017 | No |
| rs7130588 | 11 | 76270683 | G/A | 0.017676 | 0.003837 | -0.009898 | 0.007744 | -0.004801 | 0.007181 | 0.015382 | 0.010256 | 0.014583 | 0.020768 | -0.044733 | 0.019254 | 21.222 | No |
| rs35032408 | 16 | 11215424 | G/T | -0.024726 | 0.004725 | 0.012778 | 0.009447 | 0.013551 | 0.008630 | -0.009001 | 0.012619 | 0.007900 | 0.025334 | 0.007647 | 0.023152 | 27.384 | No |
| rs4821837 | 22 | 39210829 | A/G | 0.022592 | 0.003916 | -0.011540 | 0.007852 | -0.028153 | 0.007095 | -0.019482 | 0.010443 | 0.006712 | 0.020989 | 0.034956 | 0.018978 | 33.283 | Yes |

**Table S79:** Asthma → Self-rated health (11 SNPs, 3 at the stricter selection threshold)

| | | | | Exposure | | | | | | Outcome | | | | | | | |
|---|---|---|---|---|---|---|---|---|---|---|---|---|---|---|---|---|---|
| SNP | Chr | Position (bp) | EA/OA | $\hat{\gamma}_o$ | SE | $\hat{\gamma}_f$ | SE | $\hat{\gamma}_m$ | SE | $\hat{\beta}_o$ | SE | $\hat{\beta}_f$ | SE | $\hat{\beta}_m$ | SE | $F$ | Strict |
| rs59899263 | 3 | 129332022 | C/T | 0.028414 | 0.006198 | -0.033760 | 0.012508 | -0.021315 | 0.011624 | -0.001748 | 0.016635 | -0.012820 | 0.033649 | 0.017729 | 0.031293 | 21.017 | No |
| rs114937106 | 5 | 9786634 | T/C | 0.044947 | 0.009751 | -0.045119 | 0.019696 | -0.045355 | 0.018508 | 0.011586 | 0.026215 | -0.057613 | 0.053071 | 0.028713 | 0.049805 | 21.247 | No |
| rs17624321 | 5 | 110453076 | G/A | 0.021186 | 0.003845 | -0.018366 | 0.007739 | -0.001885 | 0.007228 | -0.009586 | 0.010335 | -0.040981 | 0.020814 | 0.058770 | 0.019429 | 30.360 | Yes |
| rs9275210 | 6 | 32657817 | T/C | 0.019647 | 0.003923 | -0.000615 | 0.007895 | -0.009356 | 0.007165 | -0.009602 | 0.010500 | 0.003072 | 0.021214 | -0.014145 | 0.019270 | 25.082 | No |
| rs76403655 | 6 | 167761959 | G/C | -0.054425 | 0.011357 | 0.041207 | 0.022128 | 0.059542 | 0.020689 | 0.057194 | 0.030466 | -0.077732 | 0.059576 | -0.036834 | 0.055764 | 22.965 | No |
| rs72699191 | 9 | 6211813 | C/T | 0.023885 | 0.005134 | -0.011741 | 0.010253 | -0.002592 | 0.009452 | -0.025057 | 0.013776 | 0.046354 | 0.027563 | 0.002780 | 0.025447 | 21.644 | No |
| rs2760206 | 10 | 9101436 | G/A | 0.022994 | 0.004040 | -0.005931 | 0.008088 | -0.023936 | 0.007333 | -0.004191 | 0.010811 | -0.002781 | 0.021661 | 0.004865 | 0.019651 | 32.394 | Yes |
| rs3758587 | 10 | 98946244 | A/G | -0.019021 | 0.004149 | 0.004953 | 0.008286 | 0.027717 | 0.007738 | 0.008423 | 0.011145 | 0.007405 | 0.022294 | -0.033114 | 0.020821 | 21.017 | No |
| rs7130588 | 11 | 76270683 | G/A | 0.017676 | 0.003837 | -0.009898 | 0.007744 | -0.004801 | 0.007181 | 0.010178 | 0.010311 | -0.025906 | 0.020836 | -0.002656 | 0.019328 | 21.222 | No |
| rs35032408 | 16 | 11215424 | G/T | -0.024726 | 0.004725 | 0.012778 | 0.009447 | 0.013551 | 0.008630 | -0.015247 | 0.012667 | 0.042911 | 0.025396 | 0.010237 | 0.023215 | 27.384 | No |
| rs4821837 | 22 | 39210829 | A/G | 0.022592 | 0.003916 | -0.011540 | 0.007852 | -0.028153 | 0.007095 | 0.009798 | 0.010472 | -0.006768 | 0.021031 | -0.009224 | 0.019029 | 33.283 | Yes |

**Table S80:** Asthma → Subjective well-being (11 SNPs, 3 at the stricter selection threshold)

| | | | | Exposure | | | | | | Outcome | | | | | | | |
|---|---|---|---|---|---|---|---|---|---|---|---|---|---|---|---|---|---|
| SNP | Chr | Position (bp) | EA/OA | $\hat{\gamma}_o$ | SE | $\hat{\gamma}_f$ | SE | $\hat{\gamma}_m$ | SE | $\hat{\beta}_o$ | SE | $\hat{\beta}_f$ | SE | $\hat{\beta}_m$ | SE | $F$ | Strict |
| rs59899263 | 3 | 129332022 | C/T | 0.028414 | 0.006198 | -0.033760 | 0.012508 | -0.021315 | 0.011624 | 0.014588 | 0.026632 | -0.003950 | 0.053911 | -0.020083 | 0.051220 | 21.017 | No |
| rs114937106 | 5 | 9786634 | T/C | 0.044947 | 0.009751 | -0.045119 | 0.019696 | -0.045355 | 0.018508 | 0.022607 | 0.042442 | 0.000423 | 0.083256 | -0.049992 | 0.081104 | 21.247 | No |
| rs17624321 | 5 | 110453076 | G/A | 0.021186 | 0.003845 | -0.018366 | 0.007739 | -0.001885 | 0.007228 | 0.012797 | 0.016691 | -0.041323 | 0.033150 | 0.017724 | 0.031291 | 30.360 | Yes |
| rs9275210 | 6 | 32657817 | T/C | 0.019647 | 0.003923 | -0.000615 | 0.007895 | -0.009356 | 0.007165 | -0.023020 | 0.016924 | -0.032828 | 0.033626 | 0.062556 | 0.030860 | 25.082 | No |
| rs76403655 | 6 | 167761959 | G/C | -0.054425 | 0.011357 | 0.041207 | 0.022128 | 0.059542 | 0.020689 | 0.057305 | 0.048901 | 0.015949 | 0.096286 | -0.126629 | 0.089945 | 22.965 | No |
| rs72699191 | 9 | 6211813 | C/T | 0.023885 | 0.005134 | -0.011741 | 0.010253 | -0.002592 | 0.009452 | -0.008928 | 0.022068 | 0.021513 | 0.044327 | 0.012944 | 0.041202 | 21.644 | No |
| rs2760206 | 10 | 9101436 | G/A | 0.022994 | 0.004040 | -0.005931 | 0.008088 | -0.023936 | 0.007333 | 0.008073 | 0.017472 | -0.069332 | 0.034679 | 0.052216 | 0.031605 | 32.394 | Yes |
| rs3758587 | 10 | 98946244 | A/G | -0.019021 | 0.004149 | 0.004953 | 0.008286 | 0.027717 | 0.007738 | 0.017471 | 0.018168 | -0.001413 | 0.035301 | -0.036240 | 0.033269 | 21.017 | No |
| rs7130588 | 11 | 76270683 | G/A | 0.017676 | 0.003837 | -0.009898 | 0.007744 | -0.004801 | 0.007181 | 0.016822 | 0.016511 | -0.032609 | 0.033170 | 0.008154 | 0.031255 | 21.222 | No |
| rs35032408 | 16 | 11215424 | G/T | -0.024726 | 0.004725 | 0.012778 | 0.009447 | 0.013551 | 0.008630 | -0.037087 | 0.020353 | 0.124474 | 0.039760 | -0.046501 | 0.037066 | 27.384 | No |
| rs4821837 | 22 | 39210829 | A/G | 0.022592 | 0.003916 | -0.011540 | 0.007852 | -0.028153 | 0.007095 | 0.026957 | 0.016919 | 0.022429 | 0.033427 | -0.060904 | 0.030512 | 33.283 | Yes |

**Table S81:** Asthma $\rightarrow$ Systolic blood pressure (11 SNPs, 3 at the stricter selection threshold)

| | | | | Exposure | | | | | | Outcome | | | | | | | |
|---|---|---|---|---|---|---|---|---|---|---|---|---|---|---|---|---|---|
| SNP | Chr | Position (bp) | EA/OA | $\hat{\gamma}_o$ | SE | $\hat{\gamma}_f$ | SE | $\hat{\gamma}_m$ | SE | $\hat{\beta}_o$ | SE | $\hat{\beta}_f$ | SE | $\hat{\beta}_m$ | SE | $F$ | Strict |
| rs59899263 | 3 | 129332022 | C/T | 0.028414 | 0.006198 | -0.033760 | 0.012508 | -0.021315 | 0.011624 | 0.007671 | 0.016600 | 0.006030 | 0.033784 | -0.020189 | 0.031439 | 21.017 | No |
| rs114937106 | 5 | 9786634 | T/C | 0.044947 | 0.009751 | -0.045119 | 0.019696 | -0.045355 | 0.018508 | -0.029221 | 0.026123 | 0.074891 | 0.053311 | -0.020008 | 0.050104 | 21.247 | No |
| rs17624321 | 5 | 110453076 | G/A | 0.021186 | 0.003845 | -0.018366 | 0.007739 | -0.001885 | 0.007228 | 0.000421 | 0.010315 | -0.022551 | 0.020920 | 0.017556 | 0.019569 | 30.360 | Yes |
| rs9275210 | 6 | 32657817 | T/C | 0.019647 | 0.003923 | -0.000615 | 0.007895 | -0.009356 | 0.007165 | 0.022459 | 0.010466 | -0.013489 | 0.021298 | -0.008808 | 0.019371 | 25.082 | No |
| rs76403655 | 6 | 167761959 | G/C | -0.054425 | 0.011357 | 0.041207 | 0.022128 | 0.059542 | 0.020689 | 0.035431 | 0.030449 | -0.092630 | 0.059675 | 0.027233 | 0.055845 | 22.965 | No |
| rs72699191 | 9 | 6211813 | C/T | 0.023885 | 0.005134 | -0.011741 | 0.010253 | -0.002592 | 0.009452 | -0.007135 | 0.013744 | -0.003895 | 0.027687 | 0.010595 | 0.025556 | 21.644 | No |
| rs2760206 | 10 | 9101436 | G/A | 0.022994 | 0.004040 | -0.005931 | 0.008088 | -0.023936 | 0.007333 | 0.014318 | 0.010768 | -0.017820 | 0.021801 | -0.002474 | 0.019798 | 32.394 | Yes |
| rs3758587 | 10 | 98946244 | A/G | -0.019021 | 0.004149 | 0.004953 | 0.008286 | 0.027717 | 0.007738 | 0.007447 | 0.011138 | 0.022307 | 0.022398 | -0.032662 | 0.020930 | 21.017 | No |
| rs7130588 | 11 | 76270683 | G/A | 0.017676 | 0.003837 | -0.009898 | 0.007744 | -0.004801 | 0.007181 | 0.011307 | 0.010294 | 0.012165 | 0.020939 | -0.018846 | 0.019434 | 21.222 | No |
| rs35032408 | 16 | 11215424 | G/T | -0.024726 | 0.004725 | 0.012778 | 0.009447 | 0.013551 | 0.008630 | 0.007229 | 0.012626 | -0.003986 | 0.025494 | -0.011917 | 0.023322 | 27.384 | No |
| rs4821837 | 22 | 39210829 | A/G | 0.022592 | 0.003916 | -0.011540 | 0.007852 | -0.028153 | 0.007095 | 0.011946 | 0.010445 | -0.012369 | 0.021184 | -0.016711 | 0.019191 | 33.283 | Yes |

### BMI

**Table S82:** BMI → Age at first birth (18 SNPs, 2 at the stricter selection threshold)

| | | | | Exposure | | | | | | Outcome | | | | | | | |
|---|---|---|---|---|---|---|---|---|---|---|---|---|---|---|---|---|---|
| SNP | Chr | Position (bp) | EA/OA | $\hat{\gamma}_o$ | SE | $\hat{\gamma}_f$ | SE | $\hat{\gamma}_m$ | SE | $\hat{\beta}_o$ | SE | $\hat{\beta}_f$ | SE | $\hat{\beta}_m$ | SE | $F$ | Strict |
| rs509325 | 1 | 177894591 | G/T | 0.061853 | 0.012082 | 0.007326 | 0.024541 | -0.036951 | 0.022612 | -0.002417 | 0.019392 | -0.018194 | 0.041263 | 0.001888 | 0.037792 | 26.209 | No |
| rs7561317 | 2 | 644953 | G/A | 0.061172 | 0.012843 | -0.019888 | 0.025887 | 0.005432 | 0.024166 | -0.021156 | 0.020420 | 0.062422 | 0.043283 | -0.043812 | 0.040675 | 22.687 | No |
| rs10203386 | 2 | 25136866 | A/T | 0.051859 | 0.010142 | 0.006610 | 0.020477 | -0.047482 | 0.018550 | -0.013442 | 0.016156 | -0.021956 | 0.033890 | 0.037751 | 0.030668 | 26.146 | No |
| rs3933629 | 2 | 203766367 | C/T | 0.045931 | 0.010040 | -0.044683 | 0.020211 | -0.023105 | 0.018394 | -0.016251 | 0.016105 | 0.021222 | 0.033302 | 0.017794 | 0.030100 | 20.929 | No |
| rs4241978 | 4 | 54760517 | T/C | -0.061839 | 0.013361 | 0.066714 | 0.027036 | 0.064442 | 0.024873 | 0.005335 | 0.021331 | -0.016652 | 0.044258 | 0.012839 | 0.040905 | 21.421 | No |
| rs35599734 | 4 | 173534579 | G/A | 0.047069 | 0.009969 | -0.047943 | 0.019771 | -0.028542 | 0.018472 | 0.008217 | 0.015931 | 0.036443 | 0.032357 | -0.056111 | 0.030178 | 22.293 | No |
| rs2071464 | 6 | 32809076 | A/G | 0.047052 | 0.010073 | -0.043088 | 0.020326 | -0.028716 | 0.018581 | -0.024266 | 0.016149 | -0.035683 | 0.033347 | 0.068068 | 0.030413 | 21.819 | No |
| rs4724320 | 7 | 44815334 | T/A | 0.046919 | 0.010118 | -0.081197 | 0.020512 | 0.009025 | 0.018781 | 0.020573 | 0.016253 | -0.029838 | 0.034050 | -0.030179 | 0.031014 | 21.503 | No |
| rs112314569 | 7 | 154206311 | G/A | -0.177038 | 0.036590 | 0.219116 | 0.073479 | 0.083030 | 0.069124 | -0.064855 | 0.057470 | 0.044730 | 0.120550 | 0.084466 | 0.115770 | 23.410 | No |
| rs116175364 | 9 | 137007876 | A/G | 0.176075 | 0.035406 | -0.303843 | 0.073415 | -0.056947 | 0.068856 | -0.068379 | 0.058269 | -0.020049 | 0.119785 | 0.114114 | 0.115402 | 24.731 | No |
| rs73401311 | 11 | 6771625 | A/G | -0.092284 | 0.018586 | 0.075470 | 0.037747 | 0.090881 | 0.034803 | 0.072361 | 0.029503 | 0.065186 | 0.061984 | -0.205893 | 0.058138 | 24.654 | No |
| rs117231757 | 12 | 125046095 | A/G | 0.089869 | 0.019365 | -0.070823 | 0.038921 | -0.097334 | 0.036086 | -0.015444 | 0.030684 | 0.010653 | 0.066514 | 0.015150 | 0.060799 | 21.537 | No |
| rs17670298 | 13 | 55009998 | G/A | -0.053956 | 0.011637 | 0.063039 | 0.023657 | 0.037465 | 0.021710 | -0.022358 | 0.018503 | 0.035536 | 0.038589 | 0.012750 | 0.035378 | 21.498 | No |
| rs7990281 | 13 | 96952559 | C/T | 0.047617 | 0.010117 | -0.045476 | 0.020457 | -0.019055 | 0.018491 | -0.001662 | 0.016179 | 0.044393 | 0.033984 | -0.057394 | 0.030648 | 22.152 | No |
| rs12443420 | 15 | 73097404 | T/C | -0.079305 | 0.016270 | 0.129086 | 0.032937 | 0.021773 | 0.030535 | 0.049586 | 0.025865 | -0.021247 | 0.054942 | -0.071262 | 0.051243 | 23.759 | No |
| rs1421085 | 16 | 53800954 | C/T | 0.068191 | 0.009782 | 0.009072 | 0.020127 | 0.009757 | 0.018698 | 0.017240 | 0.015715 | -0.013720 | 0.032836 | -0.015447 | 0.030573 | 48.596 | Yes |
| rs590215 | 18 | 57904088 | T/C | 0.065511 | 0.011272 | -0.015672 | 0.023024 | -0.021261 | 0.021049 | -0.020285 | 0.018101 | 0.001495 | 0.038117 | 0.026754 | 0.034573 | 33.777 | Yes |
| rs17060047 | 18 | 74618715 | G/A | -0.151225 | 0.031587 | 0.083151 | 0.064943 | 0.229456 | 0.060902 | 0.061052 | 0.049695 | 0.071612 | 0.106649 | -0.202406 | 0.100417 | 22.921 | No |

**Table S83:** BMI $\rightarrow$ Age at menarche (18 SNPs, 2 at the stricter selection threshold)

| | | | | Exposure | | | | | | Outcome | | | | | | | |
|---|---|---|---|---|---|---|---|---|---|---|---|---|---|---|---|---|---|
| SNP | Chr | Position (bp) | EA/OA | $\hat{\gamma}_o$ | SE | $\hat{\gamma}_f$ | SE | $\hat{\gamma}_m$ | SE | $\hat{\beta}_o$ | SE | $\hat{\beta}_f$ | SE | $\hat{\beta}_m$ | SE | $F$ | Strict |
| rs509325 | 1 | 177894591 | G/T | 0.061853 | 0.012082 | 0.007326 | 0.024541 | -0.036951 | 0.022612 | -0.026287 | 0.016587 | -0.058874 | 0.032979 | 0.029353 | 0.029995 | 26.209 | No |
| rs7561317 | 2 | 644953 | G/A | 0.061172 | 0.012843 | -0.019888 | 0.025887 | 0.005432 | 0.024166 | -0.054499 | 0.017473 | -0.039551 | 0.035123 | 0.057090 | 0.032659 | 22.687 | No |
| rs10203386 | 2 | 25136866 | A/T | 0.051859 | 0.010142 | 0.006610 | 0.020477 | -0.047482 | 0.018550 | -0.029695 | 0.013958 | 0.026354 | 0.027809 | 0.000699 | 0.024936 | 26.146 | No |
| rs3933629 | 2 | 203766367 | C/T | 0.045931 | 0.010040 | -0.044683 | 0.020211 | -0.023105 | 0.018394 | -0.016890 | 0.013804 | -0.018042 | 0.027220 | 0.029562 | 0.024501 | 20.929 | No |
| rs4241978 | 4 | 54760517 | T/C | -0.061839 | 0.013361 | 0.066714 | 0.027036 | 0.064442 | 0.024873 | 0.006971 | 0.018207 | -0.003385 | 0.036688 | 0.004863 | 0.033593 | 21.421 | No |
| rs35599734 | 4 | 173534579 | G/A | 0.047069 | 0.009969 | -0.047943 | 0.019771 | -0.028542 | 0.018472 | -0.013786 | 0.013675 | 0.003804 | 0.026657 | 0.015847 | 0.024778 | 22.293 | No |
| rs2071464 | 6 | 32809076 | A/G | 0.047052 | 0.010073 | -0.043088 | 0.020326 | -0.028716 | 0.018581 | 0.003484 | 0.013809 | -0.008734 | 0.027493 | 0.011525 | 0.024930 | 21.819 | No |
| rs4724320 | 7 | 44815334 | T/A | 0.046919 | 0.010118 | -0.081197 | 0.020512 | 0.009025 | 0.018781 | 0.001157 | 0.013905 | -0.012047 | 0.027654 | 0.014613 | 0.025031 | 21.503 | No |
| rs112314569 | 7 | 154206311 | G/A | -0.177038 | 0.036590 | 0.219116 | 0.073479 | 0.083030 | 0.069124 | 0.016029 | 0.049153 | -0.021260 | 0.101229 | 0.012198 | 0.093872 | 23.410 | No |
| rs116175364 | 9 | 137007876 | A/G | 0.176075 | 0.035406 | -0.303843 | 0.073415 | -0.056947 | 0.068856 | -0.005167 | 0.048762 | 0.053801 | 0.098332 | -0.060668 | 0.091610 | 24.731 | No |
| rs73401311 | 11 | 6771625 | A/G | -0.092284 | 0.018586 | 0.075470 | 0.037747 | 0.090881 | 0.034803 | 0.000331 | 0.025591 | -0.032541 | 0.051087 | 0.026877 | 0.046988 | 24.654 | No |
| rs117231757 | 12 | 125046095 | A/G | 0.089869 | 0.019365 | -0.070823 | 0.038921 | -0.097334 | 0.036086 | -0.032821 | 0.026310 | 0.084332 | 0.052191 | -0.019436 | 0.048275 | 21.537 | No |
| rs17670298 | 13 | 55009998 | G/A | -0.053956 | 0.011637 | 0.063039 | 0.023657 | 0.037465 | 0.021710 | 0.020688 | 0.015980 | -0.054259 | 0.031773 | 0.022276 | 0.028853 | 21.498 | No |
| rs7990281 | 13 | 96952559 | C/T | 0.047617 | 0.010117 | -0.045476 | 0.020457 | -0.019055 | 0.018491 | -0.002628 | 0.013904 | -0.036824 | 0.027632 | 0.039166 | 0.024693 | 22.152 | No |
| rs12443420 | 15 | 73097404 | T/C | -0.079305 | 0.016270 | 0.129086 | 0.032937 | 0.021773 | 0.030535 | 0.017088 | 0.022192 | -0.055807 | 0.044686 | 0.028767 | 0.041048 | 23.759 | No |
| rs1421085 | 16 | 53800954 | C/T | 0.068191 | 0.009782 | 0.009072 | 0.020127 | 0.009757 | 0.018698 | -0.048474 | 0.013415 | 0.033973 | 0.026755 | -0.029230 | 0.024761 | 48.596 | Yes |
| rs590215 | 18 | 57904088 | T/C | 0.065511 | 0.011272 | -0.015672 | 0.023024 | -0.021261 | 0.021049 | 0.016636 | 0.015473 | -0.043837 | 0.030969 | 0.009981 | 0.028006 | 33.777 | Yes |
| rs17060047 | 18 | 74618715 | G/A | -0.151225 | 0.031587 | 0.083151 | 0.064943 | 0.229456 | 0.060902 | 0.028929 | 0.043288 | -0.001541 | 0.086972 | -0.056720 | 0.081439 | 22.921 | No |

**Table S84:** BMI $\rightarrow$ Asthma (18 SNPs, 2 at the stricter selection threshold)

| | | | | Exposure | | | | | | Outcome | | | | | | | |
|---|---|---|---|---|---|---|---|---|---|---|---|---|---|---|---|---|---|
| SNP | Chr | Position (bp) | EA/OA | $\hat{\gamma}_o$ | SE | $\hat{\gamma}_f$ | SE | $\hat{\gamma}_m$ | SE | $\hat{\beta}_o$ | SE | $\hat{\beta}_f$ | SE | $\hat{\beta}_m$ | SE | $F$ | Strict |
| rs509325 | 1 | 177894591 | G/T | 0.061853 | 0.012082 | 0.007326 | 0.024541 | -0.036951 | 0.022612 | 0.004283 | 0.004681 | -0.013515 | 0.009417 | 0.008289 | 0.008649 | 26.209 | No |
| rs7561317 | 2 | 644953 | G/A | 0.061172 | 0.012843 | -0.019888 | 0.025887 | 0.005432 | 0.024166 | -0.000952 | 0.004943 | 0.001691 | 0.009919 | 0.001695 | 0.009236 | 22.687 | No |
| rs10203386 | 2 | 25136866 | A/T | 0.051859 | 0.010142 | 0.006610 | 0.020477 | -0.047482 | 0.018550 | 0.001709 | 0.003947 | -0.012689 | 0.007866 | 0.009674 | 0.007104 | 26.146 | No |
| rs3933629 | 2 | 203766367 | C/T | 0.045931 | 0.010040 | -0.044683 | 0.020211 | -0.023105 | 0.018394 | 0.004538 | 0.003906 | 0.001709 | 0.007764 | -0.006175 | 0.007043 | 20.929 | No |
| rs4241978 | 4 | 54760517 | T/C | -0.061839 | 0.013361 | 0.066714 | 0.027036 | 0.064442 | 0.024873 | 0.003215 | 0.005166 | -0.002773 | 0.010349 | -0.000511 | 0.009498 | 21.421 | No |
| rs35599734 | 4 | 173534579 | G/A | 0.047069 | 0.009969 | -0.047943 | 0.019771 | -0.028542 | 0.018472 | -0.004792 | 0.003839 | -0.001792 | 0.007555 | 0.009529 | 0.007046 | 22.293 | No |
| rs2071464 | 6 | 32809076 | A/G | 0.047052 | 0.010073 | -0.043088 | 0.020326 | -0.028716 | 0.018581 | 0.007530 | 0.003918 | -0.004235 | 0.007812 | 0.002375 | 0.007117 | 21.819 | No |
| rs4724320 | 7 | 44815334 | T/A | 0.046919 | 0.010118 | -0.081197 | 0.020512 | 0.009025 | 0.018781 | -0.000410 | 0.003929 | -0.007383 | 0.007882 | 0.009796 | 0.007187 | 21.503 | No |
| rs112314569 | 7 | 154206311 | G/A | -0.177038 | 0.036590 | 0.219116 | 0.073479 | 0.083030 | 0.069124 | -0.000064 | 0.014002 | 0.046420 | 0.028131 | -0.043411 | 0.026409 | 23.410 | No |
| rs116175364 | 9 | 137007876 | A/G | 0.176075 | 0.035406 | -0.303843 | 0.073415 | -0.056947 | 0.068856 | -0.001610 | 0.013592 | 0.001770 | 0.027986 | 0.004555 | 0.026269 | 24.731 | No |
| rs73401311 | 11 | 6771625 | A/G | -0.092284 | 0.018586 | 0.075470 | 0.037747 | 0.090881 | 0.034803 | -0.002179 | 0.007181 | -0.007140 | 0.014438 | 0.012798 | 0.013323 | 24.654 | No |
| rs117231757 | 12 | 125046095 | A/G | 0.089869 | 0.019365 | -0.070823 | 0.038921 | -0.097334 | 0.036086 | 0.015477 | 0.007463 | -0.003984 | 0.014888 | -0.022740 | 0.013761 | 21.537 | No |
| rs17670298 | 13 | 55009998 | G/A | -0.053956 | 0.011637 | 0.063039 | 0.023657 | 0.037465 | 0.021710 | 0.004896 | 0.004513 | -0.005198 | 0.009063 | -0.007238 | 0.008296 | 21.498 | No |
| rs7990281 | 13 | 96952559 | C/T | 0.047617 | 0.010117 | -0.045476 | 0.020457 | -0.019055 | 0.018491 | 0.000695 | 0.003934 | -0.000196 | 0.007845 | -0.000486 | 0.007067 | 22.152 | No |
| rs12443420 | 15 | 73097404 | T/C | -0.079305 | 0.016270 | 0.129086 | 0.032937 | 0.021773 | 0.030535 | 0.004459 | 0.006274 | -0.004190 | 0.012610 | -0.002105 | 0.011668 | 23.759 | No |
| rs1421085 | 16 | 53800954 | C/T | 0.068191 | 0.009782 | 0.009072 | 0.020127 | 0.009757 | 0.018698 | -0.004339 | 0.003765 | 0.006886 | 0.007696 | 0.004132 | 0.007138 | 48.596 | Yes |
| rs590215 | 18 | 57904088 | T/C | 0.065511 | 0.011272 | -0.015672 | 0.023024 | -0.021261 | 0.021049 | -0.002333 | 0.004370 | 0.002585 | 0.008840 | 0.004099 | 0.008055 | 33.777 | Yes |
| rs17060047 | 18 | 74618715 | G/A | -0.151225 | 0.031587 | 0.083151 | 0.064943 | 0.229456 | 0.060902 | -0.000854 | 0.012112 | -0.009557 | 0.024835 | 0.020811 | 0.023249 | 22.921 | No |

**Table S85:** BMI → Cigarettes per day (18 SNPs, 2 at the stricter selection threshold)

| | | | | Exposure | | | | | | Outcome | | | | | | | |
|---|---|---|---|---|---|---|---|---|---|---|---|---|---|---|---|---|---|
| SNP | Chr | Position (bp) | EA/OA | $\hat{\gamma}_o$ | SE | $\hat{\gamma}_f$ | SE | $\hat{\gamma}_m$ | SE | $\hat{\beta}_o$ | SE | $\hat{\beta}_f$ | SE | $\hat{\beta}_m$ | SE | $F$ | Strict |
| rs509325 | 1 | 177894591 | G/T | 0.061853 | 0.012082 | 0.007326 | 0.024541 | -0.036951 | 0.022612 | -0.013414 | 0.022407 | 0.047344 | 0.047739 | -0.010601 | 0.044210 | 26.209 | No |
| rs7561317 | 2 | 644953 | G/A | 0.061172 | 0.012843 | -0.019888 | 0.025887 | 0.005432 | 0.024166 | 0.013615 | 0.024264 | -0.009771 | 0.051182 | 0.009561 | 0.047064 | 22.687 | No |
| rs10203386 | 2 | 25136866 | A/T | 0.051859 | 0.010142 | 0.006610 | 0.020477 | -0.047482 | 0.018550 | -0.004350 | 0.019071 | -0.004970 | 0.039932 | 0.020007 | 0.035966 | 26.146 | No |
| rs3933629 | 2 | 203766367 | C/T | 0.045931 | 0.010040 | -0.044683 | 0.020211 | -0.023105 | 0.018394 | -0.011818 | 0.018754 | 0.034580 | 0.039900 | 0.003584 | 0.035777 | 20.929 | No |
| rs4241978 | 4 | 54760517 | T/C | -0.061839 | 0.013361 | 0.066714 | 0.027036 | 0.064442 | 0.024873 | -0.022381 | 0.025042 | 0.078429 | 0.053053 | -0.025055 | 0.048200 | 21.421 | No |
| rs35599734 | 4 | 173534579 | G/A | 0.047069 | 0.009969 | -0.047943 | 0.019771 | -0.028542 | 0.018472 | -0.010745 | 0.018523 | 0.024931 | 0.038781 | -0.002502 | 0.036373 | 22.293 | No |
| rs2071464 | 6 | 32809076 | A/G | 0.047052 | 0.010073 | -0.043088 | 0.020326 | -0.028716 | 0.018581 | 0.024729 | 0.018999 | -0.066524 | 0.040845 | 0.016898 | 0.036867 | 21.819 | No |
| rs4724320 | 7 | 44815334 | T/A | 0.046919 | 0.010118 | -0.081197 | 0.020512 | 0.009025 | 0.018781 | 0.010619 | 0.018968 | -0.009521 | 0.040100 | 0.007232 | 0.037005 | 21.503 | No |
| rs112314569 | 7 | 154206311 | G/A | -0.177038 | 0.036590 | 0.219116 | 0.073479 | 0.083030 | 0.069124 | -0.014412 | 0.066725 | 0.042015 | 0.146746 | -0.034992 | 0.140776 | 23.410 | No |
| rs116175364 | 9 | 137007876 | A/G | 0.176075 | 0.035406 | -0.303843 | 0.073415 | -0.056947 | 0.068856 | 0.085626 | 0.066754 | -0.045354 | 0.165414 | -0.099043 | 0.155754 | 24.731 | No |
| rs73401311 | 11 | 6771625 | A/G | -0.092284 | 0.018586 | 0.075470 | 0.037747 | 0.090881 | 0.034803 | -0.093025 | 0.034716 | 0.171682 | 0.072998 | 0.004437 | 0.066580 | 24.654 | No |
| rs117231757 | 12 | 125046095 | A/G | 0.089869 | 0.019365 | -0.070823 | 0.038921 | -0.097334 | 0.036086 | 0.007206 | 0.035905 | -0.019819 | 0.074748 | 0.024251 | 0.071451 | 21.537 | No |
| rs17670298 | 13 | 55009998 | G/A | -0.053956 | 0.011637 | 0.063039 | 0.023657 | 0.037465 | 0.021710 | -0.017810 | 0.021921 | 0.031740 | 0.046417 | 0.022257 | 0.042720 | 21.498 | No |
| rs7990281 | 13 | 96952559 | C/T | 0.047617 | 0.010117 | -0.045476 | 0.020457 | -0.019055 | 0.018491 | -0.002301 | 0.019020 | -0.018732 | 0.040326 | 0.030888 | 0.036492 | 22.152 | No |
| rs12443420 | 15 | 73097404 | T/C | -0.079305 | 0.016270 | 0.129086 | 0.032937 | 0.021773 | 0.030535 | -0.005037 | 0.030168 | 0.020353 | 0.063770 | -0.033627 | 0.059788 | 23.759 | No |
| rs1421085 | 16 | 53800954 | C/T | 0.068191 | 0.009782 | 0.009072 | 0.020127 | 0.009757 | 0.018698 | -0.005302 | 0.018328 | -0.033582 | 0.038048 | 0.028434 | 0.035362 | 48.596 | Yes |
| rs590215 | 18 | 57904088 | T/C | 0.065511 | 0.011272 | -0.015672 | 0.023024 | -0.021261 | 0.021049 | 0.016558 | 0.021319 | -0.050991 | 0.045382 | 0.034298 | 0.041412 | 33.777 | Yes |
| rs17060047 | 18 | 74618715 | G/A | -0.151225 | 0.031587 | 0.083151 | 0.064943 | 0.229456 | 0.060902 | -0.078750 | 0.057821 | 0.063520 | 0.126150 | 0.083546 | 0.116733 | 22.921 | No |

**Table S86:** BMI → Cognitive performance (18 SNPs, 2 at the stricter selection threshold)

| | | | | Exposure | | | | | | Outcome | | | | | | | |
|---|---|---|---|---|---|---|---|---|---|---|---|---|---|---|---|---|---|
| SNP | Chr | Position (bp) | EA/OA | $\hat{\gamma}_o$ | SE | $\hat{\gamma}_f$ | SE | $\hat{\gamma}_m$ | SE | $\hat{\beta}_o$ | SE | $\hat{\beta}_f$ | SE | $\hat{\beta}_m$ | SE | $F$ | Strict |
| rs509325 | 1 | 177894591 | G/T | 0.061853 | 0.012082 | 0.007326 | 0.024541 | -0.036951 | 0.022612 | -0.050558 | 0.019850 | 0.017360 | 0.039284 | 0.070090 | 0.036056 | 26.209 | No |
| rs7561317 | 2 | 644953 | G/A | 0.061172 | 0.012843 | -0.019888 | 0.025887 | 0.005432 | 0.024166 | -0.009085 | 0.020783 | -0.005980 | 0.040511 | -0.001027 | 0.037717 | 22.687 | No |
| rs10203386 | 2 | 25136866 | A/T | 0.051859 | 0.010142 | 0.006610 | 0.020477 | -0.047482 | 0.018550 | 0.014309 | 0.016316 | -0.004957 | 0.031978 | -0.001681 | 0.029246 | 26.146 | No |
| rs3933629 | 2 | 203766367 | C/T | 0.045931 | 0.010040 | -0.044683 | 0.020211 | -0.023105 | 0.018394 | -0.002517 | 0.016260 | 0.040071 | 0.031919 | -0.016395 | 0.029366 | 20.929 | No |
| rs4241978 | 4 | 54760517 | T/C | -0.061839 | 0.013361 | 0.066714 | 0.027036 | 0.064442 | 0.024873 | -0.014392 | 0.021620 | -0.048647 | 0.042452 | 0.061547 | 0.039335 | 21.421 | No |
| rs35599734 | 4 | 173534579 | G/A | 0.047069 | 0.009969 | -0.047943 | 0.019771 | -0.028542 | 0.018472 | 0.023164 | 0.016025 | -0.079884 | 0.031209 | 0.029445 | 0.029568 | 22.293 | No |
| rs2071464 | 6 | 32809076 | A/G | 0.047052 | 0.010073 | -0.043088 | 0.020326 | -0.028716 | 0.018581 | 0.002792 | 0.016282 | -0.002525 | 0.032336 | 0.002265 | 0.030106 | 21.819 | No |
| rs4724320 | 7 | 44815334 | T/A | 0.046919 | 0.010118 | -0.081197 | 0.020512 | 0.009025 | 0.018781 | -0.033309 | 0.016333 | -0.017688 | 0.032513 | 0.045162 | 0.029963 | 21.503 | No |
| rs112314569 | 7 | 154206311 | G/A | -0.177038 | 0.036590 | 0.219116 | 0.073479 | 0.083030 | 0.069124 | 0.073644 | 0.058536 | -0.191117 | 0.123152 | 0.057245 | 0.119224 | 23.410 | No |
| rs116175364 | 9 | 137007876 | A/G | 0.176075 | 0.035406 | -0.303843 | 0.073415 | -0.056947 | 0.068856 | -0.031968 | 0.056934 | 0.085593 | 0.115772 | -0.071622 | 0.113013 | 24.731 | No |
| rs73401311 | 11 | 6771625 | A/G | -0.092284 | 0.018586 | 0.075470 | 0.037747 | 0.090881 | 0.034803 | 0.026912 | 0.029742 | 0.063781 | 0.059126 | -0.124227 | 0.055884 | 24.654 | No |
| rs117231757 | 12 | 125046095 | A/G | 0.089869 | 0.019365 | -0.070823 | 0.038921 | -0.097334 | 0.036086 | 0.018450 | 0.031141 | 0.074431 | 0.061189 | -0.117709 | 0.057100 | 21.537 | No |
| rs17670298 | 13 | 55009998 | G/A | -0.053956 | 0.011637 | 0.063039 | 0.023657 | 0.037465 | 0.021710 | 0.006123 | 0.018923 | -0.022771 | 0.037074 | 0.001386 | 0.034203 | 21.498 | No |
| rs7990281 | 13 | 96952559 | C/T | 0.047617 | 0.010117 | -0.045476 | 0.020457 | -0.019055 | 0.018491 | -0.016334 | 0.016326 | 0.018946 | 0.032044 | 0.025089 | 0.029289 | 22.152 | No |
| rs12443420 | 15 | 73097404 | T/C | -0.079305 | 0.016270 | 0.129086 | 0.032937 | 0.021773 | 0.030535 | -0.007404 | 0.026272 | -0.027305 | 0.053250 | 0.037667 | 0.050354 | 23.759 | No |
| rs1421085 | 16 | 53800954 | C/T | 0.068191 | 0.009782 | 0.009072 | 0.020127 | 0.009757 | 0.018698 | 0.010769 | 0.015816 | 0.018762 | 0.031951 | -0.028460 | 0.029814 | 48.596 | Yes |
| rs590215 | 18 | 57904088 | T/C | 0.065511 | 0.011272 | -0.015672 | 0.023024 | -0.021261 | 0.021049 | 0.010637 | 0.018352 | 0.013505 | 0.036251 | -0.060462 | 0.033702 | 33.777 | Yes |
| rs17060047 | 18 | 74618715 | G/A | -0.151225 | 0.031587 | 0.083151 | 0.064943 | 0.229456 | 0.060902 | -0.075862 | 0.049297 | 0.113282 | 0.098967 | 0.042687 | 0.092851 | 22.921 | No |

**Table S87:** BMI $\rightarrow$ Depressive symptoms (18 SNPs, 2 at the stricter selection threshold)

| | | | | Exposure | | | | | | Outcome | | | | | | | |
|---|---|---|---|---|---|---|---|---|---|---|---|---|---|---|---|---|---|
| SNP | Chr | Position (bp) | EA/OA | $\hat{\gamma}_o$ | SE | $\hat{\gamma}_f$ | SE | $\hat{\gamma}_m$ | SE | $\hat{\beta}_o$ | SE | $\hat{\beta}_f$ | SE | $\hat{\beta}_m$ | SE | $F$ | Strict |
| rs509325 | 1 | 177894591 | G/T | 0.061853 | 0.012082 | 0.007326 | 0.024541 | -0.036951 | 0.022612 | -0.016373 | 0.013008 | 0.000753 | 0.026002 | 0.021904 | 0.023929 | 26.209 | No |
| rs7561317 | 2 | 644953 | G/A | 0.061172 | 0.012843 | -0.019888 | 0.025887 | 0.005432 | 0.024166 | 0.004043 | 0.013742 | -0.025680 | 0.027460 | 0.024899 | 0.025652 | 22.687 | No |
| rs10203386 | 2 | 25136866 | A/T | 0.051859 | 0.010142 | 0.006610 | 0.020477 | -0.047482 | 0.018550 | -0.007227 | 0.010981 | 0.001684 | 0.021857 | 0.015172 | 0.019737 | 26.146 | No |
| rs3933629 | 2 | 203766367 | C/T | 0.045931 | 0.010040 | -0.044683 | 0.020211 | -0.023105 | 0.018394 | 0.018579 | 0.010848 | -0.013212 | 0.021516 | -0.021546 | 0.019503 | 20.929 | No |
| rs4241978 | 4 | 54760517 | T/C | -0.061839 | 0.013361 | 0.066714 | 0.027036 | 0.064442 | 0.024873 | -0.020700 | 0.014335 | 0.030891 | 0.028844 | 0.008687 | 0.026581 | 21.421 | No |
| rs35599734 | 4 | 173534579 | G/A | 0.047069 | 0.009969 | -0.047943 | 0.019771 | -0.028542 | 0.018472 | 0.000332 | 0.010651 | -0.017663 | 0.020964 | 0.030065 | 0.019564 | 22.293 | No |
| rs2071464 | 6 | 32809076 | A/G | 0.047052 | 0.010073 | -0.043088 | 0.020326 | -0.028716 | 0.018581 | -0.015167 | 0.010899 | 0.030797 | 0.021646 | 0.001019 | 0.019711 | 21.819 | No |
| rs4724320 | 7 | 44815334 | T/A | 0.046919 | 0.010118 | -0.081197 | 0.020512 | 0.009025 | 0.018781 | 0.004438 | 0.010921 | -0.005840 | 0.021862 | 0.002201 | 0.019911 | 21.503 | No |
| rs112314569 | 7 | 154206311 | G/A | -0.177038 | 0.036590 | 0.219116 | 0.073479 | 0.083030 | 0.069124 | 0.062514 | 0.039007 | 0.017542 | 0.078872 | -0.128875 | 0.073317 | 23.410 | No |
| rs116175364 | 9 | 137007876 | A/G | 0.176075 | 0.035406 | -0.303843 | 0.073415 | -0.056947 | 0.068856 | 0.053617 | 0.037926 | -0.137178 | 0.078414 | 0.041336 | 0.074075 | 24.731 | No |
| rs73401311 | 11 | 6771625 | A/G | -0.092284 | 0.018586 | 0.075470 | 0.037747 | 0.090881 | 0.034803 | -0.004495 | 0.019939 | -0.034769 | 0.040138 | 0.049203 | 0.036979 | 24.654 | No |
| rs117231757 | 12 | 125046095 | A/G | 0.089869 | 0.019365 | -0.070823 | 0.038921 | -0.097334 | 0.036086 | 0.008968 | 0.020744 | -0.052407 | 0.041506 | 0.033330 | 0.038349 | 21.537 | No |
| rs17670298 | 13 | 55009998 | G/A | -0.053956 | 0.011637 | 0.063039 | 0.023657 | 0.037465 | 0.021710 | -0.005710 | 0.012543 | 0.035636 | 0.025166 | -0.025966 | 0.023069 | 21.498 | No |
| rs7990281 | 13 | 96952559 | C/T | 0.047617 | 0.010117 | -0.045476 | 0.020457 | -0.019055 | 0.018491 | -0.003928 | 0.010970 | -0.008474 | 0.021893 | 0.024135 | 0.019724 | 22.152 | No |
| rs12443420 | 15 | 73097404 | T/C | -0.079305 | 0.016270 | 0.129086 | 0.032937 | 0.021773 | 0.030535 | 0.010804 | 0.017425 | -0.008245 | 0.035060 | -0.000852 | 0.032370 | 23.759 | No |
| rs1421085 | 16 | 53800954 | C/T | 0.068191 | 0.009782 | 0.009072 | 0.020127 | 0.009757 | 0.018698 | -0.011360 | 0.010464 | 0.041391 | 0.021408 | -0.003732 | 0.019881 | 48.596 | Yes |
| rs590215 | 18 | 57904088 | T/C | 0.065511 | 0.011272 | -0.015672 | 0.023024 | -0.021261 | 0.021049 | 0.012121 | 0.012157 | -0.043361 | 0.024475 | 0.015147 | 0.022297 | 33.777 | Yes |
| rs17060047 | 18 | 74618715 | G/A | -0.151225 | 0.031587 | 0.083151 | 0.064943 | 0.229456 | 0.060902 | -0.014686 | 0.033769 | 0.019698 | 0.069275 | 0.013064 | 0.064727 | 22.921 | No |

**Table S88:** BMI $\rightarrow$ Diastolic blood pressure (18 SNPs, 2 at the stricter selection threshold)

| | | | | Exposure | | | | | | Outcome | | | | | | | |
|---|---|---|---|---|---|---|---|---|---|---|---|---|---|---|---|---|---|
| SNP | Chr | Position (bp) | EA/OA | $\hat{\gamma}_o$ | SE | $\hat{\gamma}_f$ | SE | $\hat{\gamma}_m$ | SE | $\hat{\beta}_o$ | SE | $\hat{\beta}_f$ | SE | $\hat{\beta}_m$ | SE | $F$ | Strict |
| rs509325 | 1 | 177894591 | G/T | 0.061853 | 0.012082 | 0.007326 | 0.024541 | -0.036951 | 0.022612 | 0.014162 | 0.012510 | 0.002722 | 0.025495 | -0.020923 | 0.023478 | 26.209 | No |
| rs7561317 | 2 | 644953 | G/A | 0.061172 | 0.012843 | -0.019888 | 0.025887 | 0.005432 | 0.024166 | 0.010839 | 0.013264 | -0.000201 | 0.026916 | 0.016905 | 0.025109 | 22.687 | No |
| rs10203386 | 2 | 25136866 | A/T | 0.051859 | 0.010142 | 0.006610 | 0.020477 | -0.047482 | 0.018550 | 0.000296 | 0.010517 | 0.020359 | 0.021272 | -0.034309 | 0.019264 | 26.146 | No |
| rs3933629 | 2 | 203766367 | C/T | 0.045931 | 0.010040 | -0.044683 | 0.020211 | -0.023105 | 0.018394 | 0.003246 | 0.010411 | -0.017194 | 0.020980 | 0.005195 | 0.019095 | 20.929 | No |
| rs4241978 | 4 | 54760517 | T/C | -0.061839 | 0.013361 | 0.066714 | 0.027036 | 0.064442 | 0.024873 | -0.017897 | 0.013824 | 0.007383 | 0.028037 | 0.041646 | 0.025801 | 21.421 | No |
| rs35599734 | 4 | 173534579 | G/A | 0.047069 | 0.009969 | -0.047943 | 0.019771 | -0.028542 | 0.018472 | 0.017416 | 0.010298 | -0.037184 | 0.020484 | 0.009569 | 0.019118 | 22.293 | No |
| rs2071464 | 6 | 32809076 | A/G | 0.047052 | 0.010073 | -0.043088 | 0.020326 | -0.028716 | 0.018581 | 0.007352 | 0.010440 | 0.011469 | 0.021146 | -0.026336 | 0.019311 | 21.819 | No |
| rs4724320 | 7 | 44815334 | T/A | 0.046919 | 0.010118 | -0.081197 | 0.020512 | 0.009025 | 0.018781 | 0.013131 | 0.010474 | -0.025781 | 0.021319 | 0.006584 | 0.019494 | 21.503 | No |
| rs112314569 | 7 | 154206311 | G/A | -0.177038 | 0.036590 | 0.219116 | 0.073479 | 0.083030 | 0.069124 | 0.005417 | 0.037536 | 0.105404 | 0.076075 | -0.116976 | 0.071511 | 23.410 | No |
| rs116175364 | 9 | 137007876 | A/G | 0.176075 | 0.035406 | -0.303843 | 0.073415 | -0.056947 | 0.068856 | 0.035212 | 0.036431 | -0.080915 | 0.075691 | 0.002636 | 0.071084 | 24.731 | No |
| rs73401311 | 11 | 6771625 | A/G | -0.092284 | 0.018586 | 0.075470 | 0.037747 | 0.090881 | 0.034803 | -0.032982 | 0.019276 | -0.041472 | 0.039183 | 0.110085 | 0.036209 | 24.654 | No |
| rs117231757 | 12 | 125046095 | A/G | 0.089869 | 0.019365 | -0.070823 | 0.038921 | -0.097334 | 0.036086 | 0.027366 | 0.020006 | -0.032082 | 0.040341 | -0.032500 | 0.037402 | 21.537 | No |
| rs17670298 | 13 | 55009998 | G/A | -0.053956 | 0.011637 | 0.063039 | 0.023657 | 0.037465 | 0.021710 | -0.015478 | 0.012057 | -0.011545 | 0.024552 | 0.032769 | 0.022506 | 21.498 | No |
| rs7990281 | 13 | 96952559 | C/T | 0.047617 | 0.010117 | -0.045476 | 0.020457 | -0.019055 | 0.018491 | 0.015199 | 0.010485 | -0.028042 | 0.021224 | -0.008453 | 0.019172 | 22.152 | No |
| rs12443420 | 15 | 73097404 | T/C | -0.079305 | 0.016270 | 0.129086 | 0.032937 | 0.021773 | 0.030535 | -0.045187 | 0.016803 | 0.046296 | 0.034114 | 0.041765 | 0.031650 | 23.759 | No |
| rs1421085 | 16 | 53800954 | C/T | 0.068191 | 0.009782 | 0.009072 | 0.020127 | 0.009757 | 0.018698 | 0.012791 | 0.010102 | 0.010886 | 0.020848 | -0.009742 | 0.019365 | 48.596 | Yes |
| rs590215 | 18 | 57904088 | T/C | 0.065511 | 0.011272 | -0.015672 | 0.023024 | -0.021261 | 0.021049 | 0.025274 | 0.011666 | -0.024138 | 0.023940 | -0.006083 | 0.021863 | 33.777 | Yes |
| rs17060047 | 18 | 74618715 | G/A | -0.151225 | 0.031587 | 0.083151 | 0.064943 | 0.229456 | 0.060902 | -0.046079 | 0.032503 | 0.043596 | 0.067097 | 0.064051 | 0.062880 | 22.921 | No |

**Table S89:** BMI $\rightarrow$ Drinks per week (18 SNPs, 2 at the stricter selection threshold)

| | | | | Exposure | | | | | | Outcome | | | | | | | |
|---|---|---|---|---|---|---|---|---|---|---|---|---|---|---|---|---|---|
| SNP | Chr | Position (bp) | EA/OA | $\hat{\gamma}_o$ | SE | $\hat{\gamma}_f$ | SE | $\hat{\gamma}_m$ | SE | $\hat{\beta}_o$ | SE | $\hat{\beta}_f$ | SE | $\hat{\beta}_m$ | SE | $F$ | Strict |
| rs509325 | 1 | 177894591 | G/T | 0.061853 | 0.012082 | 0.007326 | 0.024541 | -0.036951 | 0.022612 | -0.035329 | 0.022257 | -0.009943 | 0.044688 | 0.064894 | 0.041440 | 26.209 | No |
| rs7561317 | 2 | 644953 | G/A | 0.061172 | 0.012843 | -0.019888 | 0.025887 | 0.005432 | 0.024166 | 0.007647 | 0.023073 | -0.030601 | 0.047001 | -0.000084 | 0.043902 | 22.687 | No |
| rs10203386 | 2 | 25136866 | A/T | 0.051859 | 0.010142 | 0.006610 | 0.020477 | -0.047482 | 0.018550 | 0.012434 | 0.018665 | -0.047327 | 0.037126 | 0.028147 | 0.033545 | 26.146 | No |
| rs3933629 | 2 | 203766367 | C/T | 0.045931 | 0.010040 | -0.044683 | 0.020211 | -0.023105 | 0.018394 | 0.034140 | 0.018542 | -0.026211 | 0.037010 | -0.048349 | 0.033449 | 20.929 | No |
| rs4241978 | 4 | 54760517 | T/C | -0.061839 | 0.013361 | 0.066714 | 0.027036 | 0.064442 | 0.024873 | 0.027195 | 0.024354 | -0.033397 | 0.048018 | -0.032280 | 0.044021 | 21.421 | No |
| rs35599734 | 4 | 173534579 | G/A | 0.047069 | 0.009969 | -0.047943 | 0.019771 | -0.028542 | 0.018472 | 0.001947 | 0.017944 | -0.002109 | 0.035550 | 0.005592 | 0.033356 | 22.293 | No |
| rs2071464 | 6 | 32809076 | A/G | 0.047052 | 0.010073 | -0.043088 | 0.020326 | -0.028716 | 0.018581 | 0.028110 | 0.018467 | -0.017435 | 0.036778 | -0.033558 | 0.033929 | 21.819 | No |
| rs4724320 | 7 | 44815334 | T/A | 0.046919 | 0.010118 | -0.081197 | 0.020512 | 0.009025 | 0.018781 | 0.002038 | 0.018680 | -0.054580 | 0.036995 | 0.035392 | 0.033548 | 21.503 | No |
| rs112314569 | 7 | 154206311 | G/A | -0.177038 | 0.036590 | 0.219116 | 0.073479 | 0.083030 | 0.069124 | 0.052981 | 0.067907 | -0.099448 | 0.142182 | 0.008493 | 0.127416 | 23.410 | No |
| rs116175364 | 9 | 137007876 | A/G | 0.176075 | 0.035406 | -0.303843 | 0.073415 | -0.056947 | 0.068856 | -0.015820 | 0.063931 | -0.064653 | 0.138251 | 0.155235 | 0.132729 | 24.731 | No |
| rs73401311 | 11 | 6771625 | A/G | -0.092284 | 0.018586 | 0.075470 | 0.037747 | 0.090881 | 0.034803 | 0.011609 | 0.033678 | -0.093281 | 0.068447 | 0.058965 | 0.064072 | 24.654 | No |
| rs117231757 | 12 | 125046095 | A/G | 0.089869 | 0.019365 | -0.070823 | 0.038921 | -0.097334 | 0.036086 | -0.080675 | 0.035055 | -0.042630 | 0.069936 | 0.209051 | 0.066382 | 21.537 | No |
| rs17670298 | 13 | 55009998 | G/A | -0.053956 | 0.011637 | 0.063039 | 0.023657 | 0.037465 | 0.021710 | 0.009463 | 0.021363 | -0.028355 | 0.042522 | -0.007918 | 0.039747 | 21.498 | No |
| rs7990281 | 13 | 96952559 | C/T | 0.047617 | 0.010117 | -0.045476 | 0.020457 | -0.019055 | 0.018491 | -0.016539 | 0.018636 | 0.033977 | 0.038154 | 0.014568 | 0.034339 | 22.152 | No |
| rs12443420 | 15 | 73097404 | T/C | -0.079305 | 0.016270 | 0.129086 | 0.032937 | 0.021773 | 0.030535 | 0.049293 | 0.029305 | -0.100438 | 0.060198 | 0.026190 | 0.055246 | 23.759 | No |
| rs1421085 | 16 | 53800954 | C/T | 0.068191 | 0.009782 | 0.009072 | 0.020127 | 0.009757 | 0.018698 | -0.034727 | 0.017889 | 0.017855 | 0.035844 | 0.024184 | 0.033290 | 48.596 | Yes |
| rs590215 | 18 | 57904088 | T/C | 0.065511 | 0.011272 | -0.015672 | 0.023024 | -0.021261 | 0.021049 | 0.012034 | 0.020697 | 0.025133 | 0.041273 | -0.059444 | 0.037597 | 33.777 | Yes |
| rs17060047 | 18 | 74618715 | G/A | -0.151225 | 0.031587 | 0.083151 | 0.064943 | 0.229456 | 0.060902 | 0.098877 | 0.058887 | -0.232369 | 0.119209 | 0.034454 | 0.109814 | 22.921 | No |

**Table S90:** BMI $\rightarrow$ Eczema (18 SNPs, 2 at the stricter selection threshold)

| | | | | Exposure | | | | | | Outcome | | | | | | | |
|---|---|---|---|---|---|---|---|---|---|---|---|---|---|---|---|---|---|
| SNP | Chr | Position (bp) | EA/OA | $\hat{\gamma}_o$ | SE | $\hat{\gamma}_f$ | SE | $\hat{\gamma}_m$ | SE | $\hat{\beta}_o$ | SE | $\hat{\beta}_f$ | SE | $\hat{\beta}_m$ | SE | $F$ | Strict |
| rs509325 | 1 | 177894591 | G/T | 0.061853 | 0.012082 | 0.007326 | 0.024541 | -0.036951 | 0.022612 | -0.003562 | 0.002330 | 0.002824 | 0.004673 | 0.004495 | 0.004281 | 26.209 | No |
| rs7561317 | 2 | 644953 | G/A | 0.061172 | 0.012843 | -0.019888 | 0.025887 | 0.005432 | 0.024166 | 0.002168 | 0.002456 | -0.000416 | 0.004908 | -0.000027 | 0.004551 | 22.687 | No |
| rs10203386 | 2 | 25136866 | A/T | 0.051859 | 0.010142 | 0.006610 | 0.020477 | -0.047482 | 0.018550 | 0.001743 | 0.001964 | 0.003440 | 0.003897 | -0.006616 | 0.003514 | 26.146 | No |
| rs3933629 | 2 | 203766367 | C/T | 0.045931 | 0.010040 | -0.044683 | 0.020211 | -0.023105 | 0.018394 | -0.000588 | 0.001943 | -0.000970 | 0.003855 | 0.002129 | 0.003488 | 20.929 | No |
| rs4241978 | 4 | 54760517 | T/C | -0.061839 | 0.013361 | 0.066714 | 0.027036 | 0.064442 | 0.024873 | 0.002707 | 0.002567 | -0.003100 | 0.005157 | -0.001939 | 0.004741 | 21.421 | No |
| rs35599734 | 4 | 173534579 | G/A | 0.047069 | 0.009969 | -0.047943 | 0.019771 | -0.028542 | 0.018472 | -0.001157 | 0.001906 | 0.006247 | 0.003759 | -0.004401 | 0.003501 | 22.293 | No |
| rs2071464 | 6 | 32809076 | A/G | 0.047052 | 0.010073 | -0.043088 | 0.020326 | -0.028716 | 0.018581 | -0.005615 | 0.001948 | 0.004149 | 0.003864 | 0.007444 | 0.003513 | 21.819 | No |
| rs4724320 | 7 | 44815334 | T/A | 0.046919 | 0.010118 | -0.081197 | 0.020512 | 0.009025 | 0.018781 | 0.000182 | 0.001955 | -0.002252 | 0.003924 | 0.001832 | 0.003563 | 21.503 | No |
| rs112314569 | 7 | 154206311 | G/A | -0.177038 | 0.036590 | 0.219116 | 0.073479 | 0.083030 | 0.069124 | -0.025855 | 0.006919 | 0.049913 | 0.014061 | 0.002678 | 0.013335 | 23.410 | No |
| rs116175364 | 9 | 137007876 | A/G | 0.176075 | 0.035406 | -0.303843 | 0.073415 | -0.056947 | 0.068856 | -0.004547 | 0.006719 | -0.017196 | 0.013754 | 0.023023 | 0.013025 | 24.731 | No |
| rs73401311 | 11 | 6771625 | A/G | -0.092284 | 0.018586 | 0.075470 | 0.037747 | 0.090881 | 0.034803 | -0.002528 | 0.003569 | -0.001722 | 0.007156 | 0.007463 | 0.006634 | 24.654 | No |
| rs117231757 | 12 | 125046095 | A/G | 0.089869 | 0.019365 | -0.070823 | 0.038921 | -0.097334 | 0.036086 | -0.001919 | 0.003711 | -0.005979 | 0.007410 | 0.011064 | 0.006833 | 21.537 | No |
| rs17670298 | 13 | 55009998 | G/A | -0.053956 | 0.011637 | 0.063039 | 0.023657 | 0.037465 | 0.021710 | -0.000231 | 0.002241 | -0.001705 | 0.004491 | 0.000452 | 0.004102 | 21.498 | No |
| rs7990281 | 13 | 96952559 | C/T | 0.047617 | 0.010117 | -0.045476 | 0.020457 | -0.019055 | 0.018491 | 0.002427 | 0.001957 | -0.002857 | 0.003884 | -0.002762 | 0.003492 | 22.152 | No |
| rs12443420 | 15 | 73097404 | T/C | -0.079305 | 0.016270 | 0.129086 | 0.032937 | 0.021773 | 0.030535 | -0.002015 | 0.003116 | 0.002738 | 0.006266 | -0.000707 | 0.005809 | 23.759 | No |
| rs1421085 | 16 | 53800954 | C/T | 0.068191 | 0.009782 | 0.009072 | 0.020127 | 0.009757 | 0.018698 | 0.003446 | 0.001871 | -0.004442 | 0.003823 | 0.000096 | 0.003542 | 48.596 | Yes |
| rs590215 | 18 | 57904088 | T/C | 0.065511 | 0.011272 | -0.015672 | 0.023024 | -0.021261 | 0.021049 | -0.001422 | 0.002168 | 0.001658 | 0.004373 | 0.001077 | 0.003976 | 33.777 | Yes |
| rs17060047 | 18 | 74618715 | G/A | -0.151225 | 0.031587 | 0.083151 | 0.064943 | 0.229456 | 0.060902 | 0.001250 | 0.005980 | 0.001964 | 0.012330 | -0.007674 | 0.011456 | 22.921 | No |

**Table S91:** BMI → Educational attainment (18 SNPs, 2 at the stricter selection threshold)

| | | | | Exposure | | | | | | Outcome | | | | | | | |
|---|---|---|---|---|---|---|---|---|---|---|---|---|---|---|---|---|---|
| SNP | Chr | Position (bp) | EA/OA | $\hat{\gamma}_o$ | SE | $\hat{\gamma}_f$ | SE | $\hat{\gamma}_m$ | SE | $\hat{\beta}_o$ | SE | $\hat{\beta}_f$ | SE | $\hat{\beta}_m$ | SE | $F$ | Strict |
| rs509325 | 1 | 177894591 | G/T | 0.061853 | 0.012082 | 0.007326 | 0.024541 | -0.036951 | 0.022612 | 0.005046 | 0.011413 | -0.029137 | 0.023015 | 0.011200 | 0.021247 | 26.209 | No |
| rs7561317 | 2 | 644953 | G/A | 0.061172 | 0.012843 | -0.019888 | 0.025887 | 0.005432 | 0.024166 | 0.005572 | 0.012200 | -0.000707 | 0.024348 | -0.021436 | 0.022751 | 22.687 | No |
| rs10203386 | 2 | 25136866 | A/T | 0.051859 | 0.010142 | 0.006610 | 0.020477 | -0.047482 | 0.018550 | -0.012255 | 0.009570 | -0.002374 | 0.019206 | 0.025520 | 0.017426 | 26.146 | No |
| rs3933629 | 2 | 203766367 | C/T | 0.045931 | 0.010040 | -0.044683 | 0.020211 | -0.023105 | 0.018394 | -0.002261 | 0.009467 | 0.010852 | 0.018879 | -0.006043 | 0.017243 | 20.929 | No |
| rs4241978 | 4 | 54760517 | T/C | -0.061839 | 0.013361 | 0.066714 | 0.027036 | 0.064442 | 0.024873 | 0.013113 | 0.012636 | 0.000973 | 0.025285 | -0.028189 | 0.023333 | 21.421 | No |
| rs35599734 | 4 | 173534579 | G/A | 0.047069 | 0.009969 | -0.047943 | 0.019771 | -0.028542 | 0.018472 | -0.001196 | 0.009464 | -0.016003 | 0.018526 | 0.004821 | 0.017336 | 22.293 | No |
| rs2071464 | 6 | 32809076 | A/G | 0.047052 | 0.010073 | -0.043088 | 0.020326 | -0.028716 | 0.018581 | 0.004100 | 0.009492 | -0.030705 | 0.019044 | 0.006511 | 0.017478 | 21.819 | No |
| rs4724320 | 7 | 44815334 | T/A | 0.046919 | 0.010118 | -0.081197 | 0.020512 | 0.009025 | 0.018781 | -0.009633 | 0.009543 | -0.009677 | 0.019167 | 0.005073 | 0.017608 | 21.503 | No |
| rs112314569 | 7 | 154206311 | G/A | -0.177038 | 0.036590 | 0.219116 | 0.073479 | 0.083030 | 0.069124 | -0.028374 | 0.034634 | 0.052888 | 0.068996 | 0.012718 | 0.065015 | 23.410 | No |
| rs116175364 | 9 | 137007876 | A/G | 0.176075 | 0.035406 | -0.303843 | 0.073415 | -0.056947 | 0.068856 | -0.012002 | 0.033613 | 0.098306 | 0.068700 | -0.101324 | 0.064601 | 24.731 | No |
| rs73401311 | 11 | 6771625 | A/G | -0.092284 | 0.018586 | 0.075470 | 0.037747 | 0.090881 | 0.034803 | 0.010121 | 0.017614 | 0.054493 | 0.035468 | -0.065923 | 0.032785 | 24.654 | No |
| rs117231757 | 12 | 125046095 | A/G | 0.089869 | 0.019365 | -0.070823 | 0.038921 | -0.097334 | 0.036086 | -0.024569 | 0.018348 | 0.065898 | 0.036446 | -0.017940 | 0.033869 | 21.537 | No |
| rs17670298 | 13 | 55009998 | G/A | -0.053956 | 0.011637 | 0.063039 | 0.023657 | 0.037465 | 0.021710 | 0.005871 | 0.011004 | 0.004444 | 0.022167 | -0.008337 | 0.020353 | 21.498 | No |
| rs7990281 | 13 | 96952559 | C/T | 0.047617 | 0.010117 | -0.045476 | 0.020457 | -0.019055 | 0.018491 | -0.001666 | 0.009529 | -0.007914 | 0.019120 | 0.010648 | 0.017331 | 22.152 | No |
| rs12443420 | 15 | 73097404 | T/C | -0.079305 | 0.016270 | 0.129086 | 0.032937 | 0.021773 | 0.030535 | 0.004882 | 0.015406 | 0.001585 | 0.030877 | -0.011097 | 0.028666 | 23.759 | No |
| rs1421085 | 16 | 53800954 | C/T | 0.068191 | 0.009782 | 0.009072 | 0.020127 | 0.009757 | 0.018698 | 0.004084 | 0.009286 | -0.012258 | 0.018900 | 0.010970 | 0.017581 | 48.596 | Yes |
| rs590215 | 18 | 57904088 | T/C | 0.065511 | 0.011272 | -0.015672 | 0.023024 | -0.021261 | 0.021049 | 0.005711 | 0.010642 | 0.005458 | 0.021589 | -0.006114 | 0.019763 | 33.777 | Yes |
| rs17060047 | 18 | 74618715 | G/A | -0.151225 | 0.031587 | 0.083151 | 0.064943 | 0.229456 | 0.060902 | 0.031088 | 0.029905 | -0.068495 | 0.060932 | 0.004166 | 0.057196 | 22.921 | No |

**Table S92:** BMI $\rightarrow$ Ever smoked (18 SNPs, 2 at the stricter selection threshold)

| | | | | Exposure | | | | | | Outcome | | | | | | | |
|---|---|---|---|---|---|---|---|---|---|---|---|---|---|---|---|---|---|
| SNP | Chr | Position (bp) | EA/OA | $\hat{\gamma}_o$ | SE | $\hat{\gamma}_f$ | SE | $\hat{\gamma}_m$ | SE | $\hat{\beta}_o$ | SE | $\hat{\beta}_f$ | SE | $\hat{\beta}_m$ | SE | $F$ | Strict |
| rs509325 | 1 | 177894591 | G/T | 0.061853 | 0.012082 | 0.007326 | 0.024541 | -0.036951 | 0.022612 | -0.001524 | 0.006158 | -0.001927 | 0.012530 | 0.011970 | 0.011528 | 26.209 | No |
| rs7561317 | 2 | 644953 | G/A | 0.061172 | 0.012843 | -0.019888 | 0.025887 | 0.005432 | 0.024166 | 0.012834 | 0.006522 | -0.001907 | 0.013195 | -0.005298 | 0.012302 | 22.687 | No |
| rs10203386 | 2 | 25136866 | A/T | 0.051859 | 0.010142 | 0.006610 | 0.020477 | -0.047482 | 0.018550 | 0.005649 | 0.005179 | 0.003223 | 0.010467 | -0.005519 | 0.009469 | 26.146 | No |
| rs3933629 | 2 | 203766367 | C/T | 0.045931 | 0.010040 | -0.044683 | 0.020211 | -0.023105 | 0.018394 | 0.003976 | 0.005129 | -0.007417 | 0.010341 | 0.000099 | 0.009390 | 20.929 | No |
| rs4241978 | 4 | 54760517 | T/C | -0.061839 | 0.013361 | 0.066714 | 0.027036 | 0.064442 | 0.024873 | -0.013392 | 0.006804 | 0.012009 | 0.013794 | 0.014145 | 0.012676 | 21.421 | No |
| rs35599734 | 4 | 173534579 | G/A | 0.047069 | 0.009969 | -0.047943 | 0.019771 | -0.028542 | 0.018472 | 0.007466 | 0.005066 | -0.003100 | 0.010085 | -0.004534 | 0.009413 | 22.293 | No |
| rs2071464 | 6 | 32809076 | A/G | 0.047052 | 0.010073 | -0.043088 | 0.020326 | -0.028716 | 0.018581 | -0.001262 | 0.005144 | 0.010163 | 0.010391 | -0.005423 | 0.009482 | 21.819 | No |
| rs4724320 | 7 | 44815334 | T/A | 0.046919 | 0.010118 | -0.081197 | 0.020512 | 0.009025 | 0.018781 | -0.010412 | 0.005159 | 0.024281 | 0.010483 | -0.004454 | 0.009578 | 21.503 | No |
| rs112314569 | 7 | 154206311 | G/A | -0.177038 | 0.036590 | 0.219116 | 0.073479 | 0.083030 | 0.069124 | -0.018137 | 0.018587 | -0.013383 | 0.037550 | 0.041925 | 0.035286 | 23.410 | No |
| rs116175364 | 9 | 137007876 | A/G | 0.176075 | 0.035406 | -0.303843 | 0.073415 | -0.056947 | 0.068856 | -0.005188 | 0.017942 | -0.004213 | 0.037541 | 0.013837 | 0.035165 | 24.731 | No |
| rs73401311 | 11 | 6771625 | A/G | -0.092284 | 0.018586 | 0.075470 | 0.037747 | 0.090881 | 0.034803 | -0.000493 | 0.009448 | -0.006840 | 0.019222 | 0.006125 | 0.017737 | 24.654 | No |
| rs117231757 | 12 | 125046095 | A/G | 0.089869 | 0.019365 | -0.070823 | 0.038921 | -0.097334 | 0.036086 | -0.004968 | 0.009839 | 0.026160 | 0.019851 | -0.013746 | 0.018378 | 21.537 | No |
| rs17670298 | 13 | 55009998 | G/A | -0.053956 | 0.011637 | 0.063039 | 0.023657 | 0.037465 | 0.021710 | 0.000762 | 0.005939 | -0.004586 | 0.012071 | 0.003318 | 0.011066 | 21.498 | No |
| rs7990281 | 13 | 96952559 | C/T | 0.047617 | 0.010117 | -0.045476 | 0.020457 | -0.019055 | 0.018491 | 0.002286 | 0.005165 | -0.011244 | 0.010439 | 0.004532 | 0.009420 | 22.152 | No |
| rs12443420 | 15 | 73097404 | T/C | -0.079305 | 0.016270 | 0.129086 | 0.032937 | 0.021773 | 0.030535 | -0.007622 | 0.008270 | -0.013159 | 0.016812 | 0.028984 | 0.015571 | 23.759 | No |
| rs1421085 | 16 | 53800954 | C/T | 0.068191 | 0.009782 | 0.009072 | 0.020127 | 0.009757 | 0.018698 | -0.001484 | 0.004968 | 0.015305 | 0.010256 | -0.006513 | 0.009520 | 48.596 | Yes |
| rs590215 | 18 | 57904088 | T/C | 0.065511 | 0.011272 | -0.015672 | 0.023024 | -0.021261 | 0.021049 | -0.004051 | 0.005753 | 0.008729 | 0.011756 | 0.001522 | 0.010734 | 33.777 | Yes |
| rs17060047 | 18 | 74618715 | G/A | -0.151225 | 0.031587 | 0.083151 | 0.064943 | 0.229456 | 0.060902 | -0.020394 | 0.016037 | -0.000675 | 0.033117 | 0.048418 | 0.031043 | 22.921 | No |

**Table S93:** BMI $\rightarrow$ Ever used cannabis (18 SNPs, 2 at the stricter selection threshold)

| | | | | Exposure | | | | | | Outcome | | | | | | | |
| --- | --- | --- | --- | --- | --- | --- | --- | --- | --- | --- | --- | --- | --- | --- | --- | --- | --- |
| SNP | Chr | Position (bp) | EA/OA | $\hat{\gamma}_o$ | SE | $\hat{\gamma}_f$ | SE | $\hat{\gamma}_m$ | SE | $\hat{\beta}_o$ | SE | $\hat{\beta}_f$ | SE | $\hat{\beta}_m$ | SE | $F$ | Strict |
| rs509325 | 1 | 177894591 | G/T | 0.061853 | 0.012082 | 0.007326 | 0.024541 | -0.036951 | 0.022612 | -0.006612 | 0.008684 | -0.013027 | 0.017500 | 0.025019 | 0.016227 | 26.209 | No |
| rs7561317 | 2 | 644953 | G/A | 0.061172 | 0.012843 | -0.019888 | 0.025887 | 0.005432 | 0.024166 | 0.010484 | 0.009005 | -0.032902 | 0.018417 | 0.014027 | 0.017214 | 22.687 | No |
| rs10203386 | 2 | 25136866 | A/T | 0.051859 | 0.010142 | 0.006610 | 0.020477 | -0.047482 | 0.018550 | 0.000032 | 0.007274 | -0.004985 | 0.014556 | 0.003752 | 0.013158 | 26.146 | No |
| rs3933629 | 2 | 203766367 | C/T | 0.045931 | 0.010040 | -0.044683 | 0.020211 | -0.023105 | 0.018394 | -0.000683 | 0.007227 | -0.006728 | 0.014482 | 0.010403 | 0.013096 | 20.929 | No |
| rs4241978 | 4 | 54760517 | T/C | -0.061839 | 0.013361 | 0.066714 | 0.027036 | 0.064442 | 0.024873 | -0.012024 | 0.009493 | 0.041209 | 0.018804 | -0.011003 | 0.017248 | 21.421 | No |
| rs35599734 | 4 | 173534579 | G/A | 0.047069 | 0.009969 | -0.047943 | 0.019771 | -0.028542 | 0.018472 | 0.001725 | 0.007003 | 0.024299 | 0.013937 | -0.027541 | 0.013075 | 22.293 | No |
| rs2071464 | 6 | 32809076 | A/G | 0.047052 | 0.010073 | -0.043088 | 0.020326 | -0.028716 | 0.018581 | 0.003940 | 0.007195 | -0.015754 | 0.014392 | 0.003896 | 0.013286 | 21.819 | No |
| rs4724320 | 7 | 44815334 | T/A | 0.046919 | 0.010118 | -0.081197 | 0.020512 | 0.009025 | 0.018781 | -0.000476 | 0.007286 | -0.006286 | 0.014480 | 0.006669 | 0.013142 | 21.503 | No |
| rs112314569 | 7 | 154206311 | G/A | -0.177038 | 0.036590 | 0.219116 | 0.073479 | 0.083030 | 0.069124 | 0.010695 | 0.026509 | 0.003118 | 0.055624 | -0.027205 | 0.049870 | 23.410 | No |
| rs116175364 | 9 | 137007876 | A/G | 0.176075 | 0.035406 | -0.303843 | 0.073415 | -0.056947 | 0.068856 | -0.000982 | 0.024960 | 0.069878 | 0.054115 | -0.055897 | 0.051934 | 24.731 | No |
| rs73401311 | 11 | 6771625 | A/G | -0.092284 | 0.018586 | 0.075470 | 0.037747 | 0.090881 | 0.034803 | 0.005471 | 0.013134 | 0.000268 | 0.026830 | -0.009735 | 0.025118 | 24.654 | No |
| rs117231757 | 12 | 125046095 | A/G | 0.089869 | 0.019365 | -0.070823 | 0.038921 | -0.097334 | 0.036086 | -0.005453 | 0.013679 | 0.008668 | 0.027355 | 0.001913 | 0.025976 | 21.537 | No |
| rs17670298 | 13 | 55009998 | G/A | -0.053956 | 0.011637 | 0.063039 | 0.023657 | 0.037465 | 0.021710 | -0.001121 | 0.008328 | -0.021875 | 0.016674 | 0.022684 | 0.015587 | 21.498 | No |
| rs7990281 | 13 | 96952559 | C/T | 0.047617 | 0.010117 | -0.045476 | 0.020457 | -0.019055 | 0.018491 | -0.002466 | 0.007260 | 0.005322 | 0.014927 | -0.001924 | 0.013440 | 22.152 | No |
| rs12443420 | 15 | 73097404 | T/C | -0.079305 | 0.016270 | 0.129086 | 0.032937 | 0.021773 | 0.030535 | -0.012557 | 0.011433 | -0.009888 | 0.023576 | 0.030736 | 0.021642 | 23.759 | No |
| rs1421085 | 16 | 53800954 | C/T | 0.068191 | 0.009782 | 0.009072 | 0.020127 | 0.009757 | 0.018698 | -0.004598 | 0.006984 | 0.010032 | 0.014046 | -0.000782 | 0.013049 | 48.596 | Yes |
| rs590215 | 18 | 57904088 | T/C | 0.065511 | 0.011272 | -0.015672 | 0.023024 | -0.021261 | 0.021049 | -0.001992 | 0.008069 | 0.004635 | 0.016145 | -0.004570 | 0.014717 | 33.777 | Yes |
| rs17060047 | 18 | 74618715 | G/A | -0.151225 | 0.031587 | 0.083151 | 0.064943 | 0.229456 | 0.060902 | 0.005770 | 0.022987 | -0.130764 | 0.046639 | 0.094349 | 0.042974 | 22.921 | No |

**Table S94:** BMI $\rightarrow$ $FEV_1$ (18 SNPs, 2 at the stricter selection threshold)

| | | | | Exposure | | | | | | Outcome | | | | | | | |
|---|---|---|---|---|---|---|---|---|---|---|---|---|---|---|---|---|---|
| SNP | Chr | Position (bp) | EA/OA | $\hat{\gamma}_o$ | SE | $\hat{\gamma}_f$ | SE | $\hat{\gamma}_m$ | SE | $\hat{\beta}_o$ | SE | $\hat{\beta}_f$ | SE | $\hat{\beta}_m$ | SE | $F$ | Strict |
| rs509325 | 1 | 177894591 | G/T | 0.061853 | 0.012082 | 0.007326 | 0.024541 | -0.036951 | 0.022612 | -0.001993 | 0.011649 | 0.005509 | 0.023442 | -0.015048 | 0.021571 | 26.209 | No |
| rs7561317 | 2 | 644953 | G/A | 0.061172 | 0.012843 | -0.019888 | 0.025887 | 0.005432 | 0.024166 | 0.017468 | 0.012322 | -0.034667 | 0.024699 | 0.008097 | 0.022973 | 22.687 | No |
| rs10203386 | 2 | 25136866 | A/T | 0.051859 | 0.010142 | 0.006610 | 0.020477 | -0.047482 | 0.018550 | 0.018702 | 0.009761 | -0.002746 | 0.019554 | -0.035295 | 0.017681 | 26.146 | No |
| rs3933629 | 2 | 203766367 | C/T | 0.045931 | 0.010040 | -0.044683 | 0.020211 | -0.023105 | 0.018394 | 0.003432 | 0.009700 | -0.018986 | 0.019357 | 0.008673 | 0.017556 | 20.929 | No |
| rs4241978 | 4 | 54760517 | T/C | -0.061839 | 0.013361 | 0.066714 | 0.027036 | 0.064442 | 0.024873 | -0.003399 | 0.012848 | 0.001996 | 0.025831 | -0.003770 | 0.023724 | 21.421 | No |
| rs35599734 | 4 | 173534579 | G/A | 0.047069 | 0.009969 | -0.047943 | 0.019771 | -0.028542 | 0.018472 | 0.002592 | 0.009570 | 0.000831 | 0.018909 | -0.012993 | 0.017648 | 22.293 | No |
| rs2071464 | 6 | 32809076 | A/G | 0.047052 | 0.010073 | -0.043088 | 0.020326 | -0.028716 | 0.018581 | -0.015698 | 0.009729 | -0.002245 | 0.019406 | 0.013153 | 0.017705 | 21.819 | No |
| rs4724320 | 7 | 44815334 | T/A | 0.046919 | 0.010118 | -0.081197 | 0.020512 | 0.009025 | 0.018781 | -0.004205 | 0.009750 | 0.027032 | 0.019555 | -0.003750 | 0.017851 | 21.503 | No |
| rs112314569 | 7 | 154206311 | G/A | -0.177038 | 0.036590 | 0.219116 | 0.073479 | 0.083030 | 0.069124 | 0.000865 | 0.034916 | -0.151852 | 0.069801 | 0.159669 | 0.065486 | 23.410 | No |
| rs116175364 | 9 | 137007876 | A/G | 0.176075 | 0.035406 | -0.303843 | 0.073415 | -0.056947 | 0.068856 | 0.012946 | 0.033719 | -0.062231 | 0.069721 | -0.010367 | 0.065796 | 24.731 | No |
| rs73401311 | 11 | 6771625 | A/G | -0.092284 | 0.018586 | 0.075470 | 0.037747 | 0.090881 | 0.034803 | -0.002436 | 0.017882 | 0.024039 | 0.035814 | -0.025344 | 0.032994 | 24.654 | No |
| rs117231757 | 12 | 125046095 | A/G | 0.089869 | 0.019365 | -0.070823 | 0.038921 | -0.097334 | 0.036086 | -0.011603 | 0.018616 | 0.024451 | 0.037137 | -0.004054 | 0.034341 | 21.537 | No |
| rs17670298 | 13 | 55009998 | G/A | -0.053956 | 0.011637 | 0.063039 | 0.023657 | 0.037465 | 0.021710 | -0.001365 | 0.011206 | 0.008360 | 0.022557 | -0.013091 | 0.020665 | 21.498 | No |
| rs7990281 | 13 | 96952559 | C/T | 0.047617 | 0.010117 | -0.045476 | 0.020457 | -0.019055 | 0.018491 | 0.011533 | 0.009774 | -0.015690 | 0.019567 | -0.006146 | 0.017622 | 22.152 | No |
| rs12443420 | 15 | 73097404 | T/C | -0.079305 | 0.016270 | 0.129086 | 0.032937 | 0.021773 | 0.030535 | -0.004673 | 0.015609 | 0.009734 | 0.031319 | 0.000404 | 0.028992 | 23.759 | No |
| rs1421085 | 16 | 53800954 | C/T | 0.068191 | 0.009782 | 0.009072 | 0.020127 | 0.009757 | 0.018698 | -0.008273 | 0.009406 | 0.028845 | 0.019160 | -0.017033 | 0.017730 | 48.596 | Yes |
| rs590215 | 18 | 57904088 | T/C | 0.065511 | 0.011272 | -0.015672 | 0.023024 | -0.021261 | 0.021049 | -0.004934 | 0.010864 | -0.028544 | 0.022010 | 0.019064 | 0.020043 | 33.777 | Yes |
| rs17060047 | 18 | 74618715 | G/A | -0.151225 | 0.031587 | 0.083151 | 0.064943 | 0.229456 | 0.060902 | -0.003612 | 0.030061 | -0.000751 | 0.061629 | -0.005240 | 0.058410 | 22.921 | No |

**Table S95:** BMI → Hay fever (18 SNPs, 2 at the stricter selection threshold)

| | | | | Exposure | | | | | | Outcome | | | | | | | |
|---|---|---|---|---|---|---|---|---|---|---|---|---|---|---|---|---|---|
| SNP | Chr | Position (bp) | EA/OA | $\hat{\gamma}_o$ | SE | $\hat{\gamma}_f$ | SE | $\hat{\gamma}_m$ | SE | $\hat{\beta}_o$ | SE | $\hat{\beta}_f$ | SE | $\hat{\beta}_m$ | SE | $F$ | Strict |
| rs509325 | 1 | 177894591 | G/T | 0.061853 | 0.012082 | 0.007326 | 0.024541 | -0.036951 | 0.022612 | 0.003610 | 0.005051 | -0.011701 | 0.010324 | 0.000405 | 0.009560 | 26.209 | No |
| rs7561317 | 2 | 644953 | G/A | 0.061172 | 0.012843 | -0.019888 | 0.025887 | 0.005432 | 0.024166 | 0.003059 | 0.005348 | -0.006287 | 0.010951 | -0.005588 | 0.010199 | 22.687 | No |
| rs10203386 | 2 | 25136866 | A/T | 0.051859 | 0.010142 | 0.006610 | 0.020477 | -0.047482 | 0.018550 | 0.000252 | 0.004256 | 0.003833 | 0.008710 | -0.004537 | 0.007918 | 26.146 | No |
| rs3933629 | 2 | 203766367 | C/T | 0.045931 | 0.010040 | -0.044683 | 0.020211 | -0.023105 | 0.018394 | -0.000915 | 0.004229 | 0.008918 | 0.008592 | -0.005032 | 0.007820 | 20.929 | No |
| rs4241978 | 4 | 54760517 | T/C | -0.061839 | 0.013361 | 0.066714 | 0.027036 | 0.064442 | 0.024873 | 0.012642 | 0.005567 | -0.000168 | 0.011470 | -0.018294 | 0.010530 | 21.421 | No |
| rs35599734 | 4 | 173534579 | G/A | 0.047069 | 0.009969 | -0.047943 | 0.019771 | -0.028542 | 0.018472 | -0.004113 | 0.004155 | -0.006047 | 0.008361 | 0.013176 | 0.007833 | 22.293 | No |
| rs2071464 | 6 | 32809076 | A/G | 0.047052 | 0.010073 | -0.043088 | 0.020326 | -0.028716 | 0.018581 | -0.000952 | 0.004222 | 0.002657 | 0.008618 | -0.004516 | 0.007898 | 21.819 | No |
| rs4724320 | 7 | 44815334 | T/A | 0.046919 | 0.010118 | -0.081197 | 0.020512 | 0.009025 | 0.018781 | -0.000518 | 0.004248 | 0.003604 | 0.008661 | -0.004554 | 0.007921 | 21.503 | No |
| rs112314569 | 7 | 154206311 | G/A | -0.177038 | 0.036590 | 0.219116 | 0.073479 | 0.083030 | 0.069124 | -0.009108 | 0.015169 | -0.056474 | 0.030849 | 0.067116 | 0.029094 | 23.410 | No |
| rs116175364 | 9 | 137007876 | A/G | 0.176075 | 0.035406 | -0.303843 | 0.073415 | -0.056947 | 0.068856 | 0.000293 | 0.014736 | -0.003146 | 0.032082 | 0.004122 | 0.030007 | 24.731 | No |
| rs73401311 | 11 | 6771625 | A/G | -0.092284 | 0.018586 | 0.075470 | 0.037747 | 0.090881 | 0.034803 | 0.002454 | 0.007727 | -0.024082 | 0.015859 | 0.016659 | 0.014734 | 24.654 | No |
| rs117231757 | 12 | 125046095 | A/G | 0.089869 | 0.019365 | -0.070823 | 0.038921 | -0.097334 | 0.036086 | -0.017951 | 0.008036 | 0.035570 | 0.016379 | -0.006158 | 0.015180 | 21.537 | No |
| rs17670298 | 13 | 55009998 | G/A | -0.053956 | 0.011637 | 0.063039 | 0.023657 | 0.037465 | 0.021710 | -0.000674 | 0.004884 | 0.003930 | 0.009967 | -0.005979 | 0.009202 | 21.498 | No |
| rs7990281 | 13 | 96952559 | C/T | 0.047617 | 0.010117 | -0.045476 | 0.020457 | -0.019055 | 0.018491 | 0.001004 | 0.004247 | -0.001517 | 0.008605 | -0.002843 | 0.007776 | 22.152 | No |
| rs12443420 | 15 | 73097404 | T/C | -0.079305 | 0.016270 | 0.129086 | 0.032937 | 0.021773 | 0.030535 | 0.001983 | 0.006770 | -0.000333 | 0.013860 | 0.000215 | 0.012880 | 23.759 | No |
| rs1421085 | 16 | 53800954 | C/T | 0.068191 | 0.009782 | 0.009072 | 0.020127 | 0.009757 | 0.018698 | 0.001378 | 0.004066 | 0.005157 | 0.008492 | -0.006884 | 0.007897 | 48.596 | Yes |
| rs590215 | 18 | 57904088 | T/C | 0.065511 | 0.011272 | -0.015672 | 0.023024 | -0.021261 | 0.021049 | -0.003549 | 0.004728 | 0.019130 | 0.009699 | -0.014716 | 0.008906 | 33.777 | Yes |
| rs17060047 | 18 | 74618715 | G/A | -0.151225 | 0.031587 | 0.083151 | 0.064943 | 0.229456 | 0.060902 | 0.004715 | 0.013120 | -0.051335 | 0.027349 | 0.034923 | 0.025461 | 22.921 | No |

**Table S96:** BMI $\rightarrow$ HDL cholesterol (18 SNPs, 2 at the stricter selection threshold)

| | | | | Exposure | | | | | | Outcome | | | | | | | |
|---|---|---|---|---|---|---|---|---|---|---|---|---|---|---|---|---|---|
| SNP | Chr | Position (bp) | EA/OA | $\hat{\gamma}_o$ | SE | $\hat{\gamma}_f$ | SE | $\hat{\gamma}_m$ | SE | $\hat{\beta}_o$ | SE | $\hat{\beta}_f$ | SE | $\hat{\beta}_m$ | SE | $F$ | Strict |
| rs509325 | 1 | 177894591 | G/T | 0.061853 | 0.012082 | 0.007326 | 0.024541 | -0.036951 | 0.022612 | -0.015836 | 0.013121 | 0.022341 | 0.026672 | -0.008479 | 0.024548 | 26.209 | No |
| rs7561317 | 2 | 644953 | G/A | 0.061172 | 0.012843 | -0.019888 | 0.025887 | 0.005432 | 0.024166 | -0.022754 | 0.013919 | -0.003489 | 0.028203 | 0.030778 | 0.026324 | 22.687 | No |
| rs10203386 | 2 | 25136866 | A/T | 0.051859 | 0.010142 | 0.006610 | 0.020477 | -0.047482 | 0.018550 | -0.010448 | 0.011043 | -0.007974 | 0.022257 | 0.014048 | 0.020153 | 26.146 | No |
| rs3933629 | 2 | 203766367 | C/T | 0.045931 | 0.010040 | -0.044683 | 0.020211 | -0.023105 | 0.018394 | -0.025033 | 0.010925 | 0.027167 | 0.022048 | 0.015083 | 0.020098 | 20.929 | No |
| rs4241978 | 4 | 54760517 | T/C | -0.061839 | 0.013361 | 0.066714 | 0.027036 | 0.064442 | 0.024873 | 0.049102 | 0.014476 | -0.036243 | 0.029280 | -0.066787 | 0.027024 | 21.421 | No |
| rs35599734 | 4 | 173534579 | G/A | 0.047069 | 0.009969 | -0.047943 | 0.019771 | -0.028542 | 0.018472 | -0.013752 | 0.010808 | 0.016342 | 0.021370 | 0.003608 | 0.019981 | 22.293 | No |
| rs2071464 | 6 | 32809076 | A/G | 0.047052 | 0.010073 | -0.043088 | 0.020326 | -0.028716 | 0.018581 | -0.030283 | 0.010940 | 0.043590 | 0.022136 | 0.011745 | 0.020238 | 21.819 | No |
| rs4724320 | 7 | 44815334 | T/A | 0.046919 | 0.010118 | -0.081197 | 0.020512 | 0.009025 | 0.018781 | -0.005390 | 0.010973 | 0.003958 | 0.022183 | 0.002768 | 0.020321 | 21.503 | No |
| rs112314569 | 7 | 154206311 | G/A | -0.177038 | 0.036590 | 0.219116 | 0.073479 | 0.083030 | 0.069124 | 0.082941 | 0.039727 | -0.150475 | 0.079783 | -0.000362 | 0.074168 | 23.410 | No |
| rs116175364 | 9 | 137007876 | A/G | 0.176075 | 0.035406 | -0.303843 | 0.073415 | -0.056947 | 0.068856 | -0.015550 | 0.038278 | 0.089072 | 0.079565 | -0.055459 | 0.074521 | 24.731 | No |
| rs73401311 | 11 | 6771625 | A/G | -0.092284 | 0.018586 | 0.075470 | 0.037747 | 0.090881 | 0.034803 | 0.038285 | 0.020252 | -0.066694 | 0.040739 | -0.004750 | 0.037506 | 24.654 | No |
| rs117231757 | 12 | 125046095 | A/G | 0.089869 | 0.019365 | -0.070823 | 0.038921 | -0.097334 | 0.036086 | -0.056298 | 0.021051 | -0.034414 | 0.042205 | 0.124418 | 0.039215 | 21.537 | No |
| rs17670298 | 13 | 55009998 | G/A | -0.053956 | 0.011637 | 0.063039 | 0.023657 | 0.037465 | 0.021710 | 0.027660 | 0.012608 | -0.009922 | 0.025554 | -0.047904 | 0.023437 | 21.498 | No |
| rs7990281 | 13 | 96952559 | C/T | 0.047617 | 0.010117 | -0.045476 | 0.020457 | -0.019055 | 0.018491 | -0.026394 | 0.010982 | 0.010340 | 0.022228 | 0.035905 | 0.020106 | 22.152 | No |
| rs12443420 | 15 | 73097404 | T/C | -0.079305 | 0.016270 | 0.129086 | 0.032937 | 0.021773 | 0.030535 | 0.013822 | 0.017639 | -0.038729 | 0.035544 | 0.001561 | 0.032924 | 23.759 | No |
| rs1421085 | 16 | 53800954 | C/T | 0.068191 | 0.009782 | 0.009072 | 0.020127 | 0.009757 | 0.018698 | -0.008746 | 0.010607 | 0.004861 | 0.021897 | -0.019393 | 0.020363 | 48.596 | Yes |
| rs590215 | 18 | 57904088 | T/C | 0.065511 | 0.011272 | -0.015672 | 0.023024 | -0.021261 | 0.021049 | -0.022159 | 0.012249 | -0.019265 | 0.025006 | 0.013920 | 0.022909 | 33.777 | Yes |
| rs17060047 | 18 | 74618715 | G/A | -0.151225 | 0.031587 | 0.083151 | 0.064943 | 0.229456 | 0.060902 | 0.072597 | 0.033827 | -0.021650 | 0.069774 | -0.112874 | 0.065961 | 22.921 | No |

**Table S97:** BMI $\rightarrow$ Height (18 SNPs, 2 at the stricter selection threshold)

| | | | | Exposure | | | | | | Outcome | | | | | | | |
| --- | --- | --- | --- | --- | --- | --- | --- | --- | --- | --- | --- | --- | --- | --- | --- | --- | --- |
| SNP | Chr | Position (bp) | EA/OA | $\hat{\gamma}_o$ | SE | $\hat{\gamma}_f$ | SE | $\hat{\gamma}_m$ | SE | $\hat{\beta}_o$ | SE | $\hat{\beta}_f$ | SE | $\hat{\beta}_m$ | SE | $F$ | Strict |
| rs509325 | 1 | 177894591 | G/T | 0.061853 | 0.012082 | 0.007326 | 0.024541 | -0.036951 | 0.022612 | 0.008905 | 0.010280 | -0.019482 | 0.020534 | 0.015070 | 0.019038 | 26.209 | No |
| rs7561317 | 2 | 644953 | G/A | 0.061172 | 0.012843 | -0.019888 | 0.025887 | 0.005432 | 0.024166 | -0.005484 | 0.011031 | 0.026318 | 0.021752 | 0.007613 | 0.020369 | 22.687 | No |
| rs10203386 | 2 | 25136866 | A/T | 0.051859 | 0.010142 | 0.006610 | 0.020477 | -0.047482 | 0.018550 | -0.039195 | 0.008603 | 0.003253 | 0.017155 | 0.005605 | 0.015599 | 26.146 | No |
| rs3933629 | 2 | 203766367 | C/T | 0.045931 | 0.010040 | -0.044683 | 0.020211 | -0.023105 | 0.018394 | -0.008565 | 0.008511 | -0.009183 | 0.016819 | 0.014851 | 0.015410 | 20.929 | No |
| rs4241978 | 4 | 54760517 | T/C | -0.061839 | 0.013361 | 0.066714 | 0.027036 | 0.064442 | 0.024873 | 0.007035 | 0.011396 | -0.007130 | 0.022599 | -0.001350 | 0.020920 | 21.421 | No |
| rs35599734 | 4 | 173534579 | G/A | 0.047069 | 0.009969 | -0.047943 | 0.019771 | -0.028542 | 0.018472 | -0.009187 | 0.008553 | -0.010610 | 0.016574 | 0.031183 | 0.015564 | 22.293 | No |
| rs2071464 | 6 | 32809076 | A/G | 0.047052 | 0.010073 | -0.043088 | 0.020326 | -0.028716 | 0.018581 | -0.006075 | 0.008534 | 0.001574 | 0.016955 | 0.002649 | 0.015640 | 21.819 | No |
| rs4724320 | 7 | 44815334 | T/A | 0.046919 | 0.010118 | -0.081197 | 0.020512 | 0.009025 | 0.018781 | -0.017366 | 0.008587 | 0.000265 | 0.017078 | 0.016441 | 0.015771 | 21.503 | No |
| rs112314569 | 7 | 154206311 | G/A | -0.177038 | 0.036590 | 0.219116 | 0.073479 | 0.083030 | 0.069124 | -0.013350 | 0.031417 | 0.029700 | 0.061598 | 0.018270 | 0.058200 | 23.410 | No |
| rs116175364 | 9 | 137007876 | A/G | 0.176075 | 0.035406 | -0.303843 | 0.073415 | -0.056947 | 0.068856 | 0.011099 | 0.030481 | 0.047286 | 0.061750 | -0.064806 | 0.058153 | 24.731 | No |
| rs73401311 | 11 | 6771625 | A/G | -0.092284 | 0.018586 | 0.075470 | 0.037747 | 0.090881 | 0.034803 | -0.008212 | 0.015874 | -0.013526 | 0.031708 | 0.028961 | 0.029269 | 24.654 | No |
| rs117231757 | 12 | 125046095 | A/G | 0.089869 | 0.019365 | -0.070823 | 0.038921 | -0.097334 | 0.036086 | -0.013799 | 0.016604 | 0.015964 | 0.032620 | 0.024876 | 0.030390 | 21.537 | No |
| rs17670298 | 13 | 55009998 | G/A | -0.053956 | 0.011637 | 0.063039 | 0.023657 | 0.037465 | 0.021710 | 0.005030 | 0.009911 | 0.008301 | 0.019837 | -0.020624 | 0.018263 | 21.498 | No |
| rs7990281 | 13 | 96952559 | C/T | 0.047617 | 0.010117 | -0.045476 | 0.020457 | -0.019055 | 0.018491 | 0.006573 | 0.008574 | -0.013490 | 0.017080 | 0.004865 | 0.015527 | 22.152 | No |
| rs12443420 | 15 | 73097404 | T/C | -0.079305 | 0.016270 | 0.129086 | 0.032937 | 0.021773 | 0.030535 | 0.012313 | 0.013927 | 0.002237 | 0.027678 | -0.013263 | 0.025754 | 23.759 | No |
| rs1421085 | 16 | 53800954 | C/T | 0.068191 | 0.009782 | 0.009072 | 0.020127 | 0.009757 | 0.018698 | -0.005545 | 0.008396 | 0.002722 | 0.016934 | 0.001592 | 0.015783 | 48.596 | Yes |
| rs590215 | 18 | 57904088 | T/C | 0.065511 | 0.011272 | -0.015672 | 0.023024 | -0.021261 | 0.021049 | 0.027189 | 0.009588 | 0.003563 | 0.019263 | -0.003998 | 0.017691 | 33.777 | Yes |
| rs17060047 | 18 | 74618715 | G/A | -0.151225 | 0.031587 | 0.083151 | 0.064943 | 0.229456 | 0.060902 | 0.008368 | 0.027188 | -0.053512 | 0.054743 | 0.045406 | 0.051522 | 22.921 | No |

**Table S98:** BMI $\rightarrow$ Hourly income (18 SNPs, 2 at the stricter selection threshold)

| | | | | Exposure | | | | | | Outcome | | | | | | | |
|---|---|---|---|---|---|---|---|---|---|---|---|---|---|---|---|---|---|
| SNP | Chr | Position (bp) | EA/OA | $\hat{\gamma}_o$ | SE | $\hat{\gamma}_f$ | SE | $\hat{\gamma}_m$ | SE | $\hat{\beta}_o$ | SE | $\hat{\beta}_f$ | SE | $\hat{\beta}_m$ | SE | $F$ | Strict |
| rs509325 | 1 | 177894591 | G/T | 0.061853 | 0.012082 | 0.007326 | 0.024541 | -0.036951 | 0.022612 | 0.004981 | 0.015110 | -0.044294 | 0.028108 | 0.027972 | 0.025477 | 26.209 | No |
| rs7561317 | 2 | 644953 | G/A | 0.061172 | 0.012843 | -0.019888 | 0.025887 | 0.005432 | 0.024166 | 0.000561 | 0.016069 | -0.019983 | 0.029543 | -0.001636 | 0.027133 | 22.687 | No |
| rs10203386 | 2 | 25136866 | A/T | 0.051859 | 0.010142 | 0.006610 | 0.020477 | -0.047482 | 0.018550 | -0.013301 | 0.012697 | -0.003259 | 0.023530 | 0.028440 | 0.020863 | 26.146 | No |
| rs3933629 | 2 | 203766367 | C/T | 0.045931 | 0.010040 | -0.044683 | 0.020211 | -0.023105 | 0.018394 | 0.019856 | 0.012594 | -0.016876 | 0.023298 | -0.016174 | 0.020830 | 20.929 | No |
| rs4241978 | 4 | 54760517 | T/C | -0.061839 | 0.013361 | 0.066714 | 0.027036 | 0.064442 | 0.024873 | -0.002595 | 0.016716 | 0.003566 | 0.030826 | -0.003038 | 0.027935 | 21.421 | No |
| rs35599734 | 4 | 173534579 | G/A | 0.047069 | 0.009969 | -0.047943 | 0.019771 | -0.028542 | 0.018472 | -0.035226 | 0.012324 | 0.024573 | 0.022437 | 0.037729 | 0.020676 | 22.293 | No |
| rs2071464 | 6 | 32809076 | A/G | 0.047052 | 0.010073 | -0.043088 | 0.020326 | -0.028716 | 0.018581 | -0.000851 | 0.012598 | -0.001772 | 0.023198 | -0.008098 | 0.020779 | 21.819 | No |
| rs4724320 | 7 | 44815334 | T/A | 0.046919 | 0.010118 | -0.081197 | 0.020512 | 0.009025 | 0.018781 | 0.016457 | 0.012607 | -0.010230 | 0.023481 | -0.024888 | 0.021072 | 21.503 | No |
| rs112314569 | 7 | 154206311 | G/A | -0.177038 | 0.036590 | 0.219116 | 0.073479 | 0.083030 | 0.069124 | -0.006547 | 0.045256 | 0.038605 | 0.085043 | -0.030910 | 0.079370 | 23.410 | No |
| rs116175364 | 9 | 137007876 | A/G | 0.176075 | 0.035406 | -0.303843 | 0.073415 | -0.056947 | 0.068856 | 0.023896 | 0.044286 | -0.175742 | 0.084477 | 0.117605 | 0.077031 | 24.731 | No |
| rs73401311 | 11 | 6771625 | A/G | -0.092284 | 0.018586 | 0.075470 | 0.037747 | 0.090881 | 0.034803 | -0.000177 | 0.023019 | 0.026188 | 0.042868 | -0.021158 | 0.038958 | 24.654 | No |
| rs117231757 | 12 | 125046095 | A/G | 0.089869 | 0.019365 | -0.070823 | 0.038921 | -0.097334 | 0.036086 | -0.009482 | 0.023921 | 0.015602 | 0.044431 | 0.002108 | 0.040791 | 21.537 | No |
| rs17670298 | 13 | 55009998 | G/A | -0.053956 | 0.011637 | 0.063039 | 0.023657 | 0.037465 | 0.021710 | 0.001300 | 0.014501 | 0.000688 | 0.026988 | -0.008632 | 0.024513 | 21.498 | No |
| rs7990281 | 13 | 96952559 | C/T | 0.047617 | 0.010117 | -0.045476 | 0.020457 | -0.019055 | 0.018491 | -0.005248 | 0.012664 | 0.013631 | 0.023424 | -0.007696 | 0.020718 | 22.152 | No |
| rs12443420 | 15 | 73097404 | T/C | -0.079305 | 0.016270 | 0.129086 | 0.032937 | 0.021773 | 0.030535 | 0.000559 | 0.020214 | -0.036209 | 0.037445 | 0.040737 | 0.034128 | 23.759 | No |
| rs1421085 | 16 | 53800954 | C/T | 0.068191 | 0.009782 | 0.009072 | 0.020127 | 0.009757 | 0.018698 | -0.005543 | 0.012185 | 0.012241 | 0.022955 | 0.003938 | 0.020973 | 48.596 | Yes |
| rs590215 | 18 | 57904088 | T/C | 0.065511 | 0.011272 | -0.015672 | 0.023024 | -0.021261 | 0.021049 | -0.003419 | 0.014077 | 0.012369 | 0.026324 | -0.000184 | 0.023568 | 33.777 | Yes |
| rs17060047 | 18 | 74618715 | G/A | -0.151225 | 0.031587 | 0.083151 | 0.064943 | 0.229456 | 0.060902 | -0.005454 | 0.039737 | -0.032004 | 0.074357 | 0.005109 | 0.068452 | 22.921 | No |

**Table S99:** BMI $\rightarrow$ Household income (18 SNPs, 2 at the stricter selection threshold)

| | | | | Exposure | | | | | | Outcome | | | | | | | |
|---|---|---|---|---|---|---|---|---|---|---|---|---|---|---|---|---|---|
| SNP | Chr | Position (bp) | EA/OA | $\hat{\gamma}_o$ | SE | $\hat{\gamma}_f$ | SE | $\hat{\gamma}_m$ | SE | $\hat{\beta}_o$ | SE | $\hat{\beta}_f$ | SE | $\hat{\beta}_m$ | SE | $F$ | Strict |
| rs509325 | 1 | 177894591 | G/T | 0.061853 | 0.012082 | 0.007326 | 0.024541 | -0.036951 | 0.022612 | 0.016333 | 0.012258 | -0.028293 | 0.024378 | -0.023841 | 0.022378 | 26.209 | No |
| rs7561317 | 2 | 644953 | G/A | 0.061172 | 0.012843 | -0.019888 | 0.025887 | 0.005432 | 0.024166 | -0.021533 | 0.012985 | 0.023641 | 0.025653 | 0.008531 | 0.023808 | 22.687 | No |
| rs10203386 | 2 | 25136866 | A/T | 0.051859 | 0.010142 | 0.006610 | 0.020477 | -0.047482 | 0.018550 | 0.000756 | 0.010340 | -0.013649 | 0.020383 | 0.003880 | 0.018345 | 26.146 | No |
| rs3933629 | 2 | 203766367 | C/T | 0.045931 | 0.010040 | -0.044683 | 0.020211 | -0.023105 | 0.018394 | -0.010870 | 0.010212 | -0.000925 | 0.020064 | 0.021879 | 0.018177 | 20.929 | No |
| rs4241978 | 4 | 54760517 | T/C | -0.061839 | 0.013361 | 0.066714 | 0.027036 | 0.064442 | 0.024873 | 0.008856 | 0.013553 | -0.018723 | 0.026748 | 0.003561 | 0.024510 | 21.421 | No |
| rs35599734 | 4 | 173534579 | G/A | 0.047069 | 0.009969 | -0.047943 | 0.019771 | -0.028542 | 0.018472 | -0.002652 | 0.010085 | -0.002478 | 0.019631 | -0.001810 | 0.018312 | 22.293 | No |
| rs2071464 | 6 | 32809076 | A/G | 0.047052 | 0.010073 | -0.043088 | 0.020326 | -0.028716 | 0.018581 | 0.010752 | 0.010250 | -0.035293 | 0.020240 | 0.001502 | 0.018410 | 21.819 | No |
| rs4724320 | 7 | 44815334 | T/A | 0.046919 | 0.010118 | -0.081197 | 0.020512 | 0.009025 | 0.018781 | 0.015618 | 0.010280 | -0.014083 | 0.020398 | -0.022444 | 0.018596 | 21.503 | No |
| rs112314569 | 7 | 154206311 | G/A | -0.177038 | 0.036590 | 0.219116 | 0.073479 | 0.083030 | 0.069124 | -0.011943 | 0.036824 | 0.005289 | 0.072709 | 0.041669 | 0.068283 | 23.410 | No |
| rs116175364 | 9 | 137007876 | A/G | 0.176075 | 0.035406 | -0.303843 | 0.073415 | -0.056947 | 0.068856 | -0.012843 | 0.035823 | -0.086598 | 0.072763 | 0.113663 | 0.068485 | 24.731 | No |
| rs73401311 | 11 | 6771625 | A/G | -0.092284 | 0.018586 | 0.075470 | 0.037747 | 0.090881 | 0.034803 | 0.003468 | 0.018858 | -0.002948 | 0.037534 | 0.001450 | 0.034728 | 24.654 | No |
| rs117231757 | 12 | 125046095 | A/G | 0.089869 | 0.019365 | -0.070823 | 0.038921 | -0.097334 | 0.036086 | -0.018462 | 0.019550 | 0.019779 | 0.038544 | 0.013638 | 0.035608 | 21.537 | No |
| rs17670298 | 13 | 55009998 | G/A | -0.053956 | 0.011637 | 0.063039 | 0.023657 | 0.037465 | 0.021710 | -0.006475 | 0.011816 | 0.009101 | 0.023386 | 0.009175 | 0.021395 | 21.498 | No |
| rs7990281 | 13 | 96952559 | C/T | 0.047617 | 0.010117 | -0.045476 | 0.020457 | -0.019055 | 0.018491 | -0.001104 | 0.010276 | 0.019837 | 0.020363 | -0.020067 | 0.018285 | 22.152 | No |
| rs12443420 | 15 | 73097404 | T/C | -0.079305 | 0.016270 | 0.129086 | 0.032937 | 0.021773 | 0.030535 | -0.010208 | 0.016495 | 0.038062 | 0.032717 | -0.015934 | 0.030233 | 23.759 | No |
| rs1421085 | 16 | 53800954 | C/T | 0.068191 | 0.009782 | 0.009072 | 0.020127 | 0.009757 | 0.018698 | 0.000956 | 0.009910 | -0.016325 | 0.019970 | 0.009022 | 0.018467 | 48.596 | Yes |
| rs590215 | 18 | 57904088 | T/C | 0.065511 | 0.011272 | -0.015672 | 0.023024 | -0.021261 | 0.021049 | 0.015567 | 0.011464 | -0.010968 | 0.022858 | -0.030592 | 0.020737 | 33.777 | Yes |
| rs17060047 | 18 | 74618715 | G/A | -0.151225 | 0.031587 | 0.083151 | 0.064943 | 0.229456 | 0.060902 | 0.015200 | 0.031962 | 0.012180 | 0.063895 | -0.042285 | 0.059472 | 22.921 | No |

**Table S100:** BMI $\rightarrow$ Migraine (18 SNPs, 2 at the stricter selection threshold)

| | | | | Exposure | | | | | | Outcome | | | | | | | |
|---|---|---|---|---|---|---|---|---|---|---|---|---|---|---|---|---|---|
| SNP | Chr | Position (bp) | EA/OA | $\hat{\gamma}_o$ | SE | $\hat{\gamma}_f$ | SE | $\hat{\gamma}_m$ | SE | $\hat{\beta}_o$ | SE | $\hat{\beta}_f$ | SE | $\hat{\beta}_m$ | SE | $F$ | Strict |
| rs509325 | 1 | 177894591 | G/T | 0.061853 | 0.012082 | 0.007326 | 0.024541 | -0.036951 | 0.022612 | -0.000605 | 0.004016 | 0.006976 | 0.008077 | -0.009646 | 0.007413 | 26.209 | No |
| rs7561317 | 2 | 644953 | G/A | 0.061172 | 0.012843 | -0.019888 | 0.025887 | 0.005432 | 0.024166 | 0.000381 | 0.004240 | -0.006313 | 0.008497 | 0.001182 | 0.007928 | 22.687 | No |
| rs10203386 | 2 | 25136866 | A/T | 0.051859 | 0.010142 | 0.006610 | 0.020477 | -0.047482 | 0.018550 | 0.000180 | 0.003389 | -0.004378 | 0.006736 | 0.004529 | 0.006093 | 26.146 | No |
| rs3933629 | 2 | 203766367 | C/T | 0.045931 | 0.010040 | -0.044683 | 0.020211 | -0.023105 | 0.018394 | -0.003369 | 0.003356 | -0.006524 | 0.006668 | 0.014580 | 0.006048 | 20.929 | No |
| rs4241978 | 4 | 54760517 | T/C | -0.061839 | 0.013361 | 0.066714 | 0.027036 | 0.064442 | 0.024873 | 0.007280 | 0.004439 | -0.013037 | 0.008874 | 0.002114 | 0.008135 | 21.421 | No |
| rs35599734 | 4 | 173534579 | G/A | 0.047069 | 0.009969 | -0.047943 | 0.019771 | -0.028542 | 0.018472 | -0.007476 | 0.003295 | 0.008342 | 0.006479 | 0.004354 | 0.006041 | 22.293 | No |
| rs2071464 | 6 | 32809076 | A/G | 0.047052 | 0.010073 | -0.043088 | 0.020326 | -0.028716 | 0.018581 | 0.003690 | 0.003368 | 0.001555 | 0.006707 | -0.009531 | 0.006108 | 21.819 | No |
| rs4724320 | 7 | 44815334 | T/A | 0.046919 | 0.010118 | -0.081197 | 0.020512 | 0.009025 | 0.018781 | 0.001614 | 0.003373 | -0.009514 | 0.006770 | 0.006521 | 0.006171 | 21.503 | No |
| rs112314569 | 7 | 154206311 | G/A | -0.177038 | 0.036590 | 0.219116 | 0.073479 | 0.083030 | 0.069124 | -0.018447 | 0.012112 | 0.013910 | 0.024227 | 0.014991 | 0.022555 | 23.410 | No |
| rs116175364 | 9 | 137007876 | A/G | 0.176075 | 0.035406 | -0.303843 | 0.073415 | -0.056947 | 0.068856 | -0.000281 | 0.011601 | 0.036626 | 0.024257 | -0.043236 | 0.022611 | 24.731 | No |
| rs73401311 | 11 | 6771625 | A/G | -0.092284 | 0.018586 | 0.075470 | 0.037747 | 0.090881 | 0.034803 | 0.005445 | 0.006174 | -0.008646 | 0.012403 | -0.000472 | 0.011414 | 24.654 | No |
| rs117231757 | 12 | 125046095 | A/G | 0.089869 | 0.019365 | -0.070823 | 0.038921 | -0.097334 | 0.036086 | -0.009803 | 0.006404 | 0.023025 | 0.012739 | -0.007280 | 0.011819 | 21.537 | No |
| rs17670298 | 13 | 55009998 | G/A | -0.053956 | 0.011637 | 0.063039 | 0.023657 | 0.037465 | 0.021710 | 0.001218 | 0.003882 | 0.002941 | 0.007774 | -0.008539 | 0.007134 | 21.498 | No |
| rs7990281 | 13 | 96952559 | C/T | 0.047617 | 0.010117 | -0.045476 | 0.020457 | -0.019055 | 0.018491 | 0.002387 | 0.003381 | -0.011005 | 0.006760 | 0.002516 | 0.006084 | 22.152 | No |
| rs12443420 | 15 | 73097404 | T/C | -0.079305 | 0.016270 | 0.129086 | 0.032937 | 0.021773 | 0.030535 | -0.002120 | 0.005389 | 0.004089 | 0.010863 | 0.002826 | 0.010071 | 23.759 | No |
| rs1421085 | 16 | 53800954 | C/T | 0.068191 | 0.009782 | 0.009072 | 0.020127 | 0.009757 | 0.018698 | -0.001395 | 0.003225 | 0.009085 | 0.006596 | -0.009319 | 0.006123 | 48.596 | Yes |
| rs590215 | 18 | 57904088 | T/C | 0.065511 | 0.011272 | -0.015672 | 0.023024 | -0.021261 | 0.021049 | -0.009862 | 0.003751 | 0.012037 | 0.007582 | 0.003740 | 0.006908 | 33.777 | Yes |
| rs17060047 | 18 | 74618715 | G/A | -0.151225 | 0.031587 | 0.083151 | 0.064943 | 0.229456 | 0.060902 | 0.012550 | 0.010367 | -0.008532 | 0.021384 | -0.018031 | 0.019947 | 22.921 | No |

**Table S101:** BMI $\rightarrow$ Morningness (18 SNPs, 2 at the stricter selection threshold)

| | | | | Exposure | | | | | | Outcome | | | | | | | |
|---|---|---|---|---|---|---|---|---|---|---|---|---|---|---|---|---|---|
| SNP | Chr | Position (bp) | EA/OA | $\hat{\gamma}_o$ | SE | $\hat{\gamma}_f$ | SE | $\hat{\gamma}_m$ | SE | $\hat{\beta}_o$ | SE | $\hat{\beta}_f$ | SE | $\hat{\beta}_m$ | SE | $F$ | Strict |
| rs509325 | 1 | 177894591 | G/T | 0.061853 | 0.012082 | 0.007326 | 0.024541 | -0.036951 | 0.022612 | 0.019103 | 0.012631 | -0.013150 | 0.025446 | -0.022755 | 0.023393 | 26.209 | No |
| rs7561317 | 2 | 644953 | G/A | 0.061172 | 0.012843 | -0.019888 | 0.025887 | 0.005432 | 0.024166 | -0.017611 | 0.013334 | 0.071176 | 0.026763 | -0.034999 | 0.024932 | 22.687 | No |
| rs10203386 | 2 | 25136866 | A/T | 0.051859 | 0.010142 | 0.006610 | 0.020477 | -0.047482 | 0.018550 | -0.016844 | 0.010638 | 0.029074 | 0.021251 | -0.011039 | 0.019199 | 26.146 | No |
| rs3933629 | 2 | 203766367 | C/T | 0.045931 | 0.010040 | -0.044683 | 0.020211 | -0.023105 | 0.018394 | -0.001283 | 0.010529 | 0.005936 | 0.020986 | 0.000201 | 0.019034 | 20.929 | No |
| rs4241978 | 4 | 54760517 | T/C | -0.061839 | 0.013361 | 0.066714 | 0.027036 | 0.064442 | 0.024873 | 0.040432 | 0.013934 | -0.049191 | 0.027975 | -0.025747 | 0.025684 | 21.421 | No |
| rs35599734 | 4 | 173534579 | G/A | 0.047069 | 0.009969 | -0.047943 | 0.019771 | -0.028542 | 0.018472 | -0.014057 | 0.010357 | 0.015483 | 0.020443 | 0.006211 | 0.019069 | 22.293 | No |
| rs2071464 | 6 | 32809076 | A/G | 0.047052 | 0.010073 | -0.043088 | 0.020326 | -0.028716 | 0.018581 | -0.004277 | 0.010569 | 0.020124 | 0.021094 | -0.009631 | 0.019218 | 21.819 | No |
| rs4724320 | 7 | 44815334 | T/A | 0.046919 | 0.010118 | -0.081197 | 0.020512 | 0.009025 | 0.018781 | 0.014090 | 0.010593 | 0.013589 | 0.021295 | -0.028177 | 0.019426 | 21.503 | No |
| rs112314569 | 7 | 154206311 | G/A | -0.177038 | 0.036590 | 0.219116 | 0.073479 | 0.083030 | 0.069124 | 0.042270 | 0.037932 | -0.214419 | 0.076027 | 0.123486 | 0.071411 | 23.410 | No |
| rs116175364 | 9 | 137007876 | A/G | 0.176075 | 0.035406 | -0.303843 | 0.073415 | -0.056947 | 0.068856 | 0.037615 | 0.036687 | 0.024503 | 0.075885 | -0.081219 | 0.071137 | 24.731 | No |
| rs73401311 | 11 | 6771625 | A/G | -0.092284 | 0.018586 | 0.075470 | 0.037747 | 0.090881 | 0.034803 | 0.004751 | 0.019352 | 0.019097 | 0.038982 | -0.019165 | 0.035913 | 24.654 | No |
| rs117231757 | 12 | 125046095 | A/G | 0.089869 | 0.019365 | -0.070823 | 0.038921 | -0.097334 | 0.036086 | -0.000393 | 0.020151 | 0.072779 | 0.040287 | -0.065038 | 0.037256 | 21.537 | No |
| rs17670298 | 13 | 55009998 | G/A | -0.053956 | 0.011637 | 0.063039 | 0.023657 | 0.037465 | 0.021710 | 0.008415 | 0.012164 | -0.024286 | 0.024513 | 0.005647 | 0.022450 | 21.498 | No |
| rs7990281 | 13 | 96952559 | C/T | 0.047617 | 0.010117 | -0.045476 | 0.020457 | -0.019055 | 0.018491 | -0.009520 | 0.010610 | 0.005162 | 0.021199 | 0.022070 | 0.019096 | 22.152 | No |
| rs12443420 | 15 | 73097404 | T/C | -0.079305 | 0.016270 | 0.129086 | 0.032937 | 0.021773 | 0.030535 | -0.018836 | 0.016936 | 0.025691 | 0.034123 | -0.005015 | 0.031577 | 23.759 | No |
| rs1421085 | 16 | 53800954 | C/T | 0.068191 | 0.009782 | 0.009072 | 0.020127 | 0.009757 | 0.018698 | 0.014359 | 0.010158 | 0.007342 | 0.020805 | 0.006299 | 0.019296 | 48.596 | Yes |
| rs590215 | 18 | 57904088 | T/C | 0.065511 | 0.011272 | -0.015672 | 0.023024 | -0.021261 | 0.021049 | 0.005247 | 0.011793 | -0.021608 | 0.023876 | 0.005210 | 0.021767 | 33.777 | Yes |
| rs17060047 | 18 | 74618715 | G/A | -0.151225 | 0.031587 | 0.083151 | 0.064943 | 0.229456 | 0.060902 | 0.023915 | 0.032765 | 0.023935 | 0.067141 | -0.076256 | 0.062886 | 22.921 | No |

**Table S102:** BMI $\rightarrow$ Myopia (18 SNPs, 2 at the stricter selection threshold)

| | | | | Exposure | | | | | | Outcome | | | | | | | |
|---|---|---|---|---|---|---|---|---|---|---|---|---|---|---|---|---|---|
| SNP | Chr | Position (bp) | EA/OA | $\hat{\gamma}_o$ | SE | $\hat{\gamma}_f$ | SE | $\hat{\gamma}_m$ | SE | $\hat{\beta}_o$ | SE | $\hat{\beta}_f$ | SE | $\hat{\beta}_m$ | SE | $F$ | Strict |
| rs509325 | 1 | 177894591 | G/T | 0.061853 | 0.012082 | 0.007326 | 0.024541 | -0.036951 | 0.022612 | 0.003094 | 0.009503 | -0.008508 | 0.016896 | 0.000417 | 0.015169 | 26.209 | No |
| rs7561317 | 2 | 644953 | G/A | 0.061172 | 0.012843 | -0.019888 | 0.025887 | 0.005432 | 0.024166 | 0.005583 | 0.009839 | -0.018919 | 0.017393 | 0.001977 | 0.016038 | 22.687 | No |
| rs10203386 | 2 | 25136866 | A/T | 0.051859 | 0.010142 | 0.006610 | 0.020477 | -0.047482 | 0.018550 | -0.005172 | 0.007851 | 0.014947 | 0.013927 | -0.013992 | 0.012289 | 26.146 | No |
| rs3933629 | 2 | 203766367 | C/T | 0.045931 | 0.010040 | -0.044683 | 0.020211 | -0.023105 | 0.018394 | -0.007360 | 0.007852 | -0.004435 | 0.013729 | 0.017553 | 0.012231 | 20.929 | No |
| rs4241978 | 4 | 54760517 | T/C | -0.061839 | 0.013361 | 0.066714 | 0.027036 | 0.064442 | 0.024873 | 0.004884 | 0.010331 | -0.013336 | 0.018134 | 0.004386 | 0.016229 | 21.421 | No |
| rs35599734 | 4 | 173534579 | G/A | 0.047069 | 0.009969 | -0.047943 | 0.019771 | -0.028542 | 0.018472 | 0.004067 | 0.007644 | -0.028363 | 0.013336 | 0.015340 | 0.012302 | 22.293 | No |
| rs2071464 | 6 | 32809076 | A/G | 0.047052 | 0.010073 | -0.043088 | 0.020326 | -0.028716 | 0.018581 | -0.000721 | 0.007897 | -0.017208 | 0.014042 | 0.017045 | 0.012535 | 21.819 | No |
| rs4724320 | 7 | 44815334 | T/A | 0.046919 | 0.010118 | -0.081197 | 0.020512 | 0.009025 | 0.018781 | -0.005095 | 0.007854 | -0.004879 | 0.014082 | 0.009418 | 0.012648 | 21.503 | No |
| rs112314569 | 7 | 154206311 | G/A | -0.177038 | 0.036590 | 0.219116 | 0.073479 | 0.083030 | 0.069124 | 0.028112 | 0.027620 | -0.085108 | 0.050913 | 0.053230 | 0.047116 | 23.410 | No |
| rs116175364 | 9 | 137007876 | A/G | 0.176075 | 0.035406 | -0.303843 | 0.073415 | -0.056947 | 0.068856 | -0.000566 | 0.026760 | 0.039970 | 0.048727 | -0.052815 | 0.045909 | 24.731 | No |
| rs73401311 | 11 | 6771625 | A/G | -0.092284 | 0.018586 | 0.075470 | 0.037747 | 0.090881 | 0.034803 | 0.002191 | 0.014474 | -0.000064 | 0.025492 | -0.008808 | 0.023307 | 24.654 | No |
| rs117231757 | 12 | 125046095 | A/G | 0.089869 | 0.019365 | -0.070823 | 0.038921 | -0.097334 | 0.036086 | 0.006250 | 0.015021 | 0.012718 | 0.026394 | -0.010801 | 0.023900 | 21.537 | No |
| rs17670298 | 13 | 55009998 | G/A | -0.053956 | 0.011637 | 0.063039 | 0.023657 | 0.037465 | 0.021710 | -0.001836 | 0.009069 | 0.001098 | 0.016088 | 0.000124 | 0.014501 | 21.498 | No |
| rs7990281 | 13 | 96952559 | C/T | 0.047617 | 0.010117 | -0.045476 | 0.020457 | -0.019055 | 0.018491 | 0.000899 | 0.007923 | 0.006640 | 0.013889 | -0.004524 | 0.012206 | 22.152 | No |
| rs12443420 | 15 | 73097404 | T/C | -0.079305 | 0.016270 | 0.129086 | 0.032937 | 0.021773 | 0.030535 | 0.001826 | 0.012427 | -0.002293 | 0.021841 | -0.000494 | 0.019945 | 23.759 | No |
| rs1421085 | 16 | 53800954 | C/T | 0.068191 | 0.009782 | 0.009072 | 0.020127 | 0.009757 | 0.018698 | 0.004943 | 0.007539 | -0.006319 | 0.013625 | -0.005845 | 0.012444 | 48.596 | Yes |
| rs590215 | 18 | 57904088 | T/C | 0.065511 | 0.011272 | -0.015672 | 0.023024 | -0.021261 | 0.021049 | 0.013242 | 0.008808 | -0.002694 | 0.015757 | -0.027222 | 0.014147 | 33.777 | Yes |
| rs17060047 | 18 | 74618715 | G/A | -0.151225 | 0.031587 | 0.083151 | 0.064943 | 0.229456 | 0.060902 | 0.021844 | 0.024010 | -0.049947 | 0.042653 | -0.001646 | 0.039687 | 22.921 | No |

**Table S103:** BMI $\rightarrow$ Neuroticism (18 SNPs, 2 at the stricter selection threshold)

| | | | | Exposure | | | | | | Outcome | | | | | | | |
|---|---|---|---|---|---|---|---|---|---|---|---|---|---|---|---|---|---|
| SNP | Chr | Position (bp) | EA/OA | $\hat{\gamma}_o$ | SE | $\hat{\gamma}_f$ | SE | $\hat{\gamma}_m$ | SE | $\hat{\beta}_o$ | SE | $\hat{\beta}_f$ | SE | $\hat{\beta}_m$ | SE | $F$ | Strict |
| rs509325 | 1 | 177894591 | G/T | 0.061853 | 0.012082 | 0.007326 | 0.024541 | -0.036951 | 0.022612 | -0.032075 | 0.013939 | 0.018442 | 0.027589 | 0.036457 | 0.025350 | 26.209 | No |
| rs7561317 | 2 | 644953 | G/A | 0.061172 | 0.012843 | -0.019888 | 0.025887 | 0.005432 | 0.024166 | -0.009830 | 0.014716 | -0.009150 | 0.029050 | 0.031971 | 0.027066 | 22.687 | No |
| rs10203386 | 2 | 25136866 | A/T | 0.051859 | 0.010142 | 0.006610 | 0.020477 | -0.047482 | 0.018550 | 0.014405 | 0.011738 | -0.028611 | 0.023268 | 0.008202 | 0.020954 | 26.146 | No |
| rs3933629 | 2 | 203766367 | C/T | 0.045931 | 0.010040 | -0.044683 | 0.020211 | -0.023105 | 0.018394 | -0.004354 | 0.011602 | 0.003456 | 0.022901 | 0.001880 | 0.020707 | 20.929 | No |
| rs4241978 | 4 | 54760517 | T/C | -0.061839 | 0.013361 | 0.066714 | 0.027036 | 0.064442 | 0.024873 | -0.010951 | 0.015342 | 0.001387 | 0.030549 | 0.013929 | 0.027962 | 21.421 | No |
| rs35599734 | 4 | 173534579 | G/A | 0.047069 | 0.009969 | -0.047943 | 0.019771 | -0.028542 | 0.018472 | 0.017190 | 0.011405 | -0.018237 | 0.022111 | 0.001615 | 0.020607 | 22.293 | No |
| rs2071464 | 6 | 32809076 | A/G | 0.047052 | 0.010073 | -0.043088 | 0.020326 | -0.028716 | 0.018581 | -0.017926 | 0.011658 | 0.029549 | 0.022961 | 0.009995 | 0.020851 | 21.819 | No |
| rs4724320 | 7 | 44815334 | T/A | 0.046919 | 0.010118 | -0.081197 | 0.020512 | 0.009025 | 0.018781 | 0.006218 | 0.011684 | 0.008568 | 0.023231 | -0.016922 | 0.021154 | 21.503 | No |
| rs112314569 | 7 | 154206311 | G/A | -0.177038 | 0.036590 | 0.219116 | 0.073479 | 0.083030 | 0.069124 | 0.054517 | 0.040924 | 0.072000 | 0.081686 | -0.168417 | 0.077627 | 23.410 | No |
| rs116175364 | 9 | 137007876 | A/G | 0.176075 | 0.035406 | -0.303843 | 0.073415 | -0.056947 | 0.068856 | 0.051539 | 0.040479 | -0.099604 | 0.082535 | 0.002795 | 0.076747 | 24.731 | No |
| rs73401311 | 11 | 6771625 | A/G | -0.092284 | 0.018586 | 0.075470 | 0.037747 | 0.090881 | 0.034803 | 0.013382 | 0.021374 | -0.032984 | 0.042642 | 0.006677 | 0.039383 | 24.654 | No |
| rs117231757 | 12 | 125046095 | A/G | 0.089869 | 0.019365 | -0.070823 | 0.038921 | -0.097334 | 0.036086 | -0.004155 | 0.022336 | 0.018573 | 0.044147 | -0.021051 | 0.040566 | 21.537 | No |
| rs17670298 | 13 | 55009998 | G/A | -0.053956 | 0.011637 | 0.063039 | 0.023657 | 0.037465 | 0.021710 | -0.000042 | 0.013387 | 0.022129 | 0.026773 | -0.026543 | 0.024497 | 21.498 | No |
| rs7990281 | 13 | 96952559 | C/T | 0.047617 | 0.010117 | -0.045476 | 0.020457 | -0.019055 | 0.018491 | -0.019770 | 0.011691 | 0.008872 | 0.023201 | 0.035976 | 0.020887 | 22.152 | No |
| rs12443420 | 15 | 73097404 | T/C | -0.079305 | 0.016270 | 0.129086 | 0.032937 | 0.021773 | 0.030535 | 0.009343 | 0.018721 | 0.000759 | 0.037205 | -0.026733 | 0.034477 | 23.759 | No |
| rs1421085 | 16 | 53800954 | C/T | 0.068191 | 0.009782 | 0.009072 | 0.020127 | 0.009757 | 0.018698 | 0.005609 | 0.011143 | -0.004948 | 0.022754 | 0.008019 | 0.021047 | 48.596 | Yes |
| rs590215 | 18 | 57904088 | T/C | 0.065511 | 0.011272 | -0.015672 | 0.023024 | -0.021261 | 0.021049 | -0.006517 | 0.013033 | -0.052509 | 0.025922 | 0.044234 | 0.023638 | 33.777 | Yes |
| rs17060047 | 18 | 74618715 | G/A | -0.151225 | 0.031587 | 0.083151 | 0.064943 | 0.229456 | 0.060902 | 0.015780 | 0.035882 | -0.105373 | 0.072722 | 0.087989 | 0.067955 | 22.921 | No |

**Table S104:** BMI $\rightarrow$ Non-HDL cholesterol (18 SNPs, 2 at the stricter selection threshold)

| | | | | Exposure | | | | | | Outcome | | | | | | | |
|---|---|---|---|---|---|---|---|---|---|---|---|---|---|---|---|---|---|
| SNP | Chr | Position (bp) | EA/OA | $\hat{\gamma}_o$ | SE | $\hat{\gamma}_f$ | SE | $\hat{\gamma}_m$ | SE | $\hat{\beta}_o$ | SE | $\hat{\beta}_f$ | SE | $\hat{\beta}_m$ | SE | $F$ | Strict |
| rs509325 | 1 | 177894591 | G/T | 0.061853 | 0.012082 | 0.007326 | 0.024541 | -0.036951 | 0.022612 | 0.005117 | 0.012702 | -0.003947 | 0.025854 | -0.021892 | 0.023843 | 26.209 | No |
| rs7561317 | 2 | 644953 | G/A | 0.061172 | 0.012843 | -0.019888 | 0.025887 | 0.005432 | 0.024166 | -0.000215 | 0.013490 | 0.019985 | 0.027264 | -0.018050 | 0.025462 | 22.687 | No |
| rs10203386 | 2 | 25136866 | A/T | 0.051859 | 0.010142 | 0.006610 | 0.020477 | -0.047482 | 0.018550 | -0.010821 | 0.010700 | 0.037930 | 0.021555 | -0.014187 | 0.019500 | 26.146 | No |
| rs3933629 | 2 | 203766367 | C/T | 0.045931 | 0.010040 | -0.044683 | 0.020211 | -0.023105 | 0.018394 | 0.005701 | 0.010584 | 0.020437 | 0.021331 | -0.007499 | 0.019419 | 20.929 | No |
| rs4241978 | 4 | 54760517 | T/C | -0.061839 | 0.013361 | 0.066714 | 0.027036 | 0.064442 | 0.024873 | -0.037170 | 0.014043 | 0.040739 | 0.028451 | 0.038641 | 0.026277 | 21.421 | No |
| rs35599734 | 4 | 173534579 | G/A | 0.047069 | 0.009969 | -0.047943 | 0.019771 | -0.028542 | 0.018472 | 0.021248 | 0.010470 | -0.030165 | 0.020753 | -0.008841 | 0.019407 | 22.293 | No |
| rs2071464 | 6 | 32809076 | A/G | 0.047052 | 0.010073 | -0.043088 | 0.020326 | -0.028716 | 0.018581 | 0.007776 | 0.010611 | -0.008495 | 0.021464 | -0.015898 | 0.019614 | 21.819 | No |
| rs4724320 | 7 | 44815334 | T/A | 0.046919 | 0.010118 | -0.081197 | 0.020512 | 0.009025 | 0.018781 | -0.010096 | 0.010642 | 0.021392 | 0.021513 | -0.016236 | 0.019714 | 21.503 | No |
| rs112314569 | 7 | 154206311 | G/A | -0.177038 | 0.036590 | 0.219116 | 0.073479 | 0.083030 | 0.069124 | 0.010407 | 0.038507 | 0.081511 | 0.077213 | -0.124700 | 0.072003 | 23.410 | No |
| rs116175364 | 9 | 137007876 | A/G | 0.176075 | 0.035406 | -0.303843 | 0.073415 | -0.056947 | 0.068856 | -0.019163 | 0.036851 | 0.011516 | 0.076588 | 0.004843 | 0.071620 | 24.731 | No |
| rs73401311 | 11 | 6771625 | A/G | -0.092284 | 0.018586 | 0.075470 | 0.037747 | 0.090881 | 0.034803 | -0.018654 | 0.019634 | -0.027811 | 0.039568 | 0.076147 | 0.036516 | 24.654 | No |
| rs117231757 | 12 | 125046095 | A/G | 0.089869 | 0.019365 | -0.070823 | 0.038921 | -0.097334 | 0.036086 | -0.010307 | 0.020345 | -0.027550 | 0.040828 | 0.033834 | 0.037733 | 21.537 | No |
| rs17670298 | 13 | 55009998 | G/A | -0.053956 | 0.011637 | 0.063039 | 0.023657 | 0.037465 | 0.021710 | -0.017014 | 0.012233 | 0.007055 | 0.024711 | 0.024309 | 0.022672 | 21.498 | No |
| rs7990281 | 13 | 96952559 | C/T | 0.047617 | 0.010117 | -0.045476 | 0.020457 | -0.019055 | 0.018491 | 0.017395 | 0.010652 | -0.011041 | 0.021455 | -0.025625 | 0.019405 | 22.152 | No |
| rs12443420 | 15 | 73097404 | T/C | -0.079305 | 0.016270 | 0.129086 | 0.032937 | 0.021773 | 0.030535 | -0.039922 | 0.017079 | 0.057851 | 0.034518 | -0.001070 | 0.031965 | 23.759 | No |
| rs1421085 | 16 | 53800954 | C/T | 0.068191 | 0.009782 | 0.009072 | 0.020127 | 0.009757 | 0.018698 | 0.002008 | 0.010285 | 0.024930 | 0.021135 | -0.038733 | 0.019648 | 48.596 | Yes |
| rs590215 | 18 | 57904088 | T/C | 0.065511 | 0.011272 | -0.015672 | 0.023024 | -0.021261 | 0.021049 | 0.002548 | 0.011870 | 0.013291 | 0.024199 | -0.020503 | 0.022117 | 33.777 | Yes |
| rs17060047 | 18 | 74618715 | G/A | -0.151225 | 0.031587 | 0.083151 | 0.064943 | 0.229456 | 0.060902 | -0.039234 | 0.033025 | 0.015538 | 0.068059 | 0.062202 | 0.064336 | 22.921 | No |

**Table S105:** BMI $\rightarrow$ Number of children (18 SNPs, 2 at the stricter selection threshold)

| | | | | Exposure | | | | | | Outcome | | | | | | | |
|---|---|---|---|---|---|---|---|---|---|---|---|---|---|---|---|---|---|
| SNP | Chr | Position (bp) | EA/OA | $\hat{\gamma}_o$ | SE | $\hat{\gamma}_f$ | SE | $\hat{\gamma}_m$ | SE | $\hat{\beta}_o$ | SE | $\hat{\beta}_f$ | SE | $\hat{\beta}_m$ | SE | $F$ | Strict |
| rs509325 | 1 | 177894591 | G/T | 0.061853 | 0.012082 | 0.007326 | 0.024541 | -0.036951 | 0.022612 | 0.010183 | 0.012506 | -0.022114 | 0.025217 | 0.003121 | 0.023182 | 26.209 | No |
| rs7561317 | 2 | 644953 | G/A | 0.061172 | 0.012843 | -0.019888 | 0.025887 | 0.005432 | 0.024166 | 0.002261 | 0.013207 | -0.003773 | 0.026528 | 0.016029 | 0.024715 | 22.687 | No |
| rs10203386 | 2 | 25136866 | A/T | 0.051859 | 0.010142 | 0.006610 | 0.020477 | -0.047482 | 0.018550 | 0.011444 | 0.010528 | -0.031914 | 0.021052 | 0.006446 | 0.019020 | 26.146 | No |
| rs3933629 | 2 | 203766367 | C/T | 0.045931 | 0.010040 | -0.044683 | 0.020211 | -0.023105 | 0.018394 | 0.016380 | 0.010425 | -0.050399 | 0.020811 | 0.022371 | 0.018879 | 20.929 | No |
| rs4241978 | 4 | 54760517 | T/C | -0.061839 | 0.013361 | 0.066714 | 0.027036 | 0.064442 | 0.024873 | -0.004610 | 0.013792 | 0.019051 | 0.027732 | -0.005685 | 0.025472 | 21.421 | No |
| rs35599734 | 4 | 173534579 | G/A | 0.047069 | 0.009969 | -0.047943 | 0.019771 | -0.028542 | 0.018472 | 0.015605 | 0.010256 | 0.000356 | 0.020272 | -0.031969 | 0.018911 | 22.293 | No |
| rs2071464 | 6 | 32809076 | A/G | 0.047052 | 0.010073 | -0.043088 | 0.020326 | -0.028716 | 0.018581 | 0.004094 | 0.010458 | -0.009579 | 0.020903 | 0.001942 | 0.019045 | 21.819 | No |
| rs4724320 | 7 | 44815334 | T/A | 0.046919 | 0.010118 | -0.081197 | 0.020512 | 0.009025 | 0.018781 | -0.022875 | 0.010484 | 0.025699 | 0.021111 | 0.023338 | 0.019268 | 21.503 | No |
| rs112314569 | 7 | 154206311 | G/A | -0.177038 | 0.036590 | 0.219116 | 0.073479 | 0.083030 | 0.069124 | 0.021309 | 0.037552 | 0.122731 | 0.075318 | -0.160907 | 0.070743 | 23.410 | No |
| rs116175364 | 9 | 137007876 | A/G | 0.176075 | 0.035406 | -0.303843 | 0.073415 | -0.056947 | 0.068856 | 0.023450 | 0.036335 | 0.072837 | 0.075308 | -0.129420 | 0.070593 | 24.731 | No |
| rs73401311 | 11 | 6771625 | A/G | -0.092284 | 0.018586 | 0.075470 | 0.037747 | 0.090881 | 0.034803 | -0.000644 | 0.019166 | -0.021004 | 0.038640 | 0.023785 | 0.035597 | 24.654 | No |
| rs117231757 | 12 | 125046095 | A/G | 0.089869 | 0.019365 | -0.070823 | 0.038921 | -0.097334 | 0.036086 | 0.025369 | 0.019966 | -0.058956 | 0.039918 | 0.012989 | 0.036913 | 21.537 | No |
| rs17670298 | 13 | 55009998 | G/A | -0.053956 | 0.011637 | 0.063039 | 0.023657 | 0.037465 | 0.021710 | -0.002882 | 0.012044 | 0.019463 | 0.024285 | -0.001411 | 0.022243 | 21.498 | No |
| rs7990281 | 13 | 96952559 | C/T | 0.047617 | 0.010117 | -0.045476 | 0.020457 | -0.019055 | 0.018491 | 0.004610 | 0.010502 | -0.025819 | 0.021010 | 0.026559 | 0.018931 | 22.152 | No |
| rs12443420 | 15 | 73097404 | T/C | -0.079305 | 0.016270 | 0.129086 | 0.032937 | 0.021773 | 0.030535 | -0.007390 | 0.016771 | 0.037074 | 0.033806 | -0.019467 | 0.031292 | 23.759 | No |
| rs1421085 | 16 | 53800954 | C/T | 0.068191 | 0.009782 | 0.009072 | 0.020127 | 0.009757 | 0.018698 | -0.004895 | 0.010062 | 0.002057 | 0.020634 | 0.002814 | 0.019136 | 48.596 | Yes |
| rs590215 | 18 | 57904088 | T/C | 0.065511 | 0.011272 | -0.015672 | 0.023024 | -0.021261 | 0.021049 | 0.012080 | 0.011676 | -0.006859 | 0.023655 | -0.009795 | 0.021572 | 33.777 | Yes |
| rs17060047 | 18 | 74618715 | G/A | -0.151225 | 0.031587 | 0.083151 | 0.064943 | 0.229456 | 0.060902 | -0.076177 | 0.032460 | 0.155414 | 0.066517 | -0.004775 | 0.062299 | 22.921 | No |

**Table S106:** BMI $\rightarrow$ Self-rated health (18 SNPs, 2 at the stricter selection threshold)

| | | | | Exposure | | | | | | Outcome | | | | | | | |
|---|---|---|---|---|---|---|---|---|---|---|---|---|---|---|---|---|---|
| SNP | Chr | Position (bp) | EA/OA | $\hat{\gamma}_o$ | SE | $\hat{\gamma}_f$ | SE | $\hat{\gamma}_m$ | SE | $\hat{\beta}_o$ | SE | $\hat{\beta}_f$ | SE | $\hat{\beta}_m$ | SE | $F$ | Strict |
| rs509325 | 1 | 177894591 | G/T | 0.061853 | 0.012082 | 0.007326 | 0.024541 | -0.036951 | 0.022612 | -0.001520 | 0.012554 | -0.001986 | 0.025278 | -0.008325 | 0.023244 | 26.209 | No |
| rs7561317 | 2 | 644953 | G/A | 0.061172 | 0.012843 | -0.019888 | 0.025887 | 0.005432 | 0.024166 | -0.002843 | 0.013266 | -0.015020 | 0.026641 | -0.002570 | 0.024845 | 22.687 | No |
| rs10203386 | 2 | 25136866 | A/T | 0.051859 | 0.010142 | 0.006610 | 0.020477 | -0.047482 | 0.018550 | 0.001933 | 0.010562 | -0.020834 | 0.021117 | 0.012144 | 0.019079 | 26.146 | No |
| rs3933629 | 2 | 203766367 | C/T | 0.045931 | 0.010040 | -0.044683 | 0.020211 | -0.023105 | 0.018394 | 0.001940 | 0.010456 | -0.000202 | 0.020848 | -0.016869 | 0.018919 | 20.929 | No |
| rs4241978 | 4 | 54760517 | T/C | -0.061839 | 0.013361 | 0.066714 | 0.027036 | 0.064442 | 0.024873 | 0.012556 | 0.013842 | -0.019435 | 0.027811 | -0.012164 | 0.025549 | 21.421 | No |
| rs35599734 | 4 | 173534579 | G/A | 0.047069 | 0.009969 | -0.047943 | 0.019771 | -0.028542 | 0.018472 | -0.004358 | 0.010305 | 0.000335 | 0.020330 | -0.000668 | 0.018964 | 22.293 | No |
| rs2071464 | 6 | 32809076 | A/G | 0.047052 | 0.010073 | -0.043088 | 0.020326 | -0.028716 | 0.018581 | -0.021019 | 0.010489 | 0.013083 | 0.020948 | 0.009179 | 0.019099 | 21.819 | No |
| rs4724320 | 7 | 44815334 | T/A | 0.046919 | 0.010118 | -0.081197 | 0.020512 | 0.009025 | 0.018781 | 0.013911 | 0.010517 | 0.001059 | 0.021156 | -0.033872 | 0.019320 | 21.503 | No |
| rs112314569 | 7 | 154206311 | G/A | -0.177038 | 0.036590 | 0.219116 | 0.073479 | 0.083030 | 0.069124 | 0.058978 | 0.037752 | -0.131055 | 0.075655 | 0.025738 | 0.071084 | 23.410 | No |
| rs116175364 | 9 | 137007876 | A/G | 0.176075 | 0.035406 | -0.303843 | 0.073415 | -0.056947 | 0.068856 | -0.069173 | 0.036583 | 0.061206 | 0.075584 | 0.065364 | 0.070816 | 24.731 | No |
| rs73401311 | 11 | 6771625 | A/G | -0.092284 | 0.018586 | 0.075470 | 0.037747 | 0.090881 | 0.034803 | 0.009110 | 0.019249 | -0.015485 | 0.038812 | 0.000022 | 0.035747 | 24.654 | No |
| rs117231757 | 12 | 125046095 | A/G | 0.089869 | 0.019365 | -0.070823 | 0.038921 | -0.097334 | 0.036086 | -0.033228 | 0.020052 | 0.002255 | 0.040051 | 0.060005 | 0.037042 | 21.537 | No |
| rs17670298 | 13 | 55009998 | G/A | -0.053956 | 0.011637 | 0.063039 | 0.023657 | 0.037465 | 0.021710 | 0.005938 | 0.012088 | -0.002610 | 0.024384 | -0.017432 | 0.022358 | 21.498 | No |
| rs7990281 | 13 | 96952559 | C/T | 0.047617 | 0.010117 | -0.045476 | 0.020457 | -0.019055 | 0.018491 | -0.012150 | 0.010531 | 0.035003 | 0.021054 | -0.022055 | 0.018980 | 22.152 | No |
| rs12443420 | 15 | 73097404 | T/C | -0.079305 | 0.016270 | 0.129086 | 0.032937 | 0.021773 | 0.030535 | 0.028621 | 0.016843 | -0.036605 | 0.033916 | -0.014895 | 0.031407 | 23.759 | No |
| rs1421085 | 16 | 53800954 | C/T | 0.068191 | 0.009782 | 0.009072 | 0.020127 | 0.009757 | 0.018698 | -0.003809 | 0.010112 | -0.013399 | 0.020700 | -0.006301 | 0.019203 | 48.596 | Yes |
| rs590215 | 18 | 57904088 | T/C | 0.065511 | 0.011272 | -0.015672 | 0.023024 | -0.021261 | 0.021049 | -0.004997 | 0.011716 | 0.031403 | 0.023718 | -0.033170 | 0.021631 | 33.777 | Yes |
| rs17060047 | 18 | 74618715 | G/A | -0.151225 | 0.031587 | 0.083151 | 0.064943 | 0.229456 | 0.060902 | 0.044746 | 0.032584 | 0.045493 | 0.066768 | -0.139648 | 0.062540 | 22.921 | No |

**Table S107:** BMI $\rightarrow$ Subjective well-being (18 SNPs, 2 at the stricter selection threshold)

| | | | | Exposure | | | | | | Outcome | | | | | | | |
|---|---|---|---|---|---|---|---|---|---|---|---|---|---|---|---|---|---|
| SNP | Chr | Position (bp) | EA/OA | $\hat{\gamma}_o$ | SE | $\hat{\gamma}_f$ | SE | $\hat{\gamma}_m$ | SE | $\hat{\beta}_o$ | SE | $\hat{\beta}_f$ | SE | $\hat{\beta}_m$ | SE | $F$ | Strict |
| rs509325 | 1 | 177894591 | G/T | 0.061853 | 0.012082 | 0.007326 | 0.024541 | -0.036951 | 0.022612 | 0.028521 | 0.020561 | 0.028154 | 0.040658 | -0.081334 | 0.037254 | 26.209 | No |
| rs7561317 | 2 | 644953 | G/A | 0.061172 | 0.012843 | -0.019888 | 0.025887 | 0.005432 | 0.024166 | 0.031959 | 0.021370 | -0.013940 | 0.041985 | -0.052453 | 0.039115 | 22.687 | No |
| rs10203386 | 2 | 25136866 | A/T | 0.051859 | 0.010142 | 0.006610 | 0.020477 | -0.047482 | 0.018550 | 0.005793 | 0.016942 | 0.005839 | 0.033058 | -0.021586 | 0.030157 | 26.146 | No |
| rs3933629 | 2 | 203766367 | C/T | 0.045931 | 0.010040 | -0.044683 | 0.020211 | -0.023105 | 0.018394 | 0.003557 | 0.016891 | -0.017293 | 0.033115 | 0.021566 | 0.030407 | 20.929 | No |
| rs4241978 | 4 | 54760517 | T/C | -0.061839 | 0.013361 | 0.066714 | 0.027036 | 0.064442 | 0.024873 | 0.012013 | 0.022361 | -0.019995 | 0.043930 | 0.009706 | 0.040630 | 21.421 | No |
| rs35599734 | 4 | 173534579 | G/A | 0.047069 | 0.009969 | -0.047943 | 0.019771 | -0.028542 | 0.018472 | -0.008771 | 0.016519 | 0.057207 | 0.032185 | -0.054538 | 0.030459 | 22.293 | No |
| rs2071464 | 6 | 32809076 | A/G | 0.047052 | 0.010073 | -0.043088 | 0.020326 | -0.028716 | 0.018581 | 0.012269 | 0.016900 | -0.028291 | 0.033515 | -0.007585 | 0.031124 | 21.819 | No |
| rs4724320 | 7 | 44815334 | T/A | 0.046919 | 0.010118 | -0.081197 | 0.020512 | 0.009025 | 0.018781 | -0.002139 | 0.016933 | 0.022871 | 0.033703 | -0.005820 | 0.031050 | 21.503 | No |
| rs112314569 | 7 | 154206311 | G/A | -0.177038 | 0.036590 | 0.219116 | 0.073479 | 0.083030 | 0.069124 | 0.005523 | 0.060288 | -0.105741 | 0.128433 | 0.062223 | 0.124411 | 23.410 | No |
| rs116175364 | 9 | 137007876 | A/G | 0.176075 | 0.035406 | -0.303843 | 0.073415 | -0.056947 | 0.068856 | 0.000610 | 0.058880 | -0.008315 | 0.121015 | -0.033879 | 0.118189 | 24.731 | No |
| rs73401311 | 11 | 6771625 | A/G | -0.092284 | 0.018586 | 0.075470 | 0.037747 | 0.090881 | 0.034803 | -0.055985 | 0.030751 | 0.089416 | 0.060994 | 0.019824 | 0.057651 | 24.654 | No |
| rs117231757 | 12 | 125046095 | A/G | 0.089869 | 0.019365 | -0.070823 | 0.038921 | -0.097334 | 0.036086 | -0.020613 | 0.032110 | -0.075399 | 0.063472 | 0.127025 | 0.059221 | 21.537 | No |
| rs17670298 | 13 | 55009998 | G/A | -0.053956 | 0.011637 | 0.063039 | 0.023657 | 0.037465 | 0.021710 | -0.023086 | 0.019546 | -0.022440 | 0.038306 | 0.068646 | 0.035360 | 21.498 | No |
| rs7990281 | 13 | 96952559 | C/T | 0.047617 | 0.010117 | -0.045476 | 0.020457 | -0.019055 | 0.018491 | -0.003578 | 0.016965 | 0.037176 | 0.033210 | -0.039903 | 0.030258 | 22.152 | No |
| rs12443420 | 15 | 73097404 | T/C | -0.079305 | 0.016270 | 0.129086 | 0.032937 | 0.021773 | 0.030535 | -0.000582 | 0.026965 | 0.005590 | 0.054637 | -0.009102 | 0.051783 | 23.759 | No |
| rs1421085 | 16 | 53800954 | C/T | 0.068191 | 0.009782 | 0.009072 | 0.020127 | 0.009757 | 0.018698 | 0.000924 | 0.016327 | 0.000369 | 0.033003 | -0.011059 | 0.030800 | 48.596 | Yes |
| rs590215 | 18 | 57904088 | T/C | 0.065511 | 0.011272 | -0.015672 | 0.023024 | -0.021261 | 0.021049 | -0.029743 | 0.019011 | 0.012506 | 0.037554 | 0.040678 | 0.034941 | 33.777 | Yes |
| rs17060047 | 18 | 74618715 | G/A | -0.151225 | 0.031587 | 0.083151 | 0.064943 | 0.229456 | 0.060902 | -0.021280 | 0.050736 | 0.010420 | 0.102681 | 0.030747 | 0.095721 | 22.921 | No |

**Table S108:** BMI → Systolic blood pressure (18 SNPs, 2 at the stricter selection threshold)

| | | | | Exposure | | | | | | Outcome | | | | | | | |
|---|---|---|---|---|---|---|---|---|---|---|---|---|---|---|---|---|---|
| SNP | Chr | Position (bp) | EA/OA | $\hat{\gamma}_o$ | SE | $\hat{\gamma}_f$ | SE | $\hat{\gamma}_m$ | SE | $\hat{\beta}_o$ | SE | $\hat{\beta}_f$ | SE | $\hat{\beta}_m$ | SE | $F$ | Strict |
| rs509325 | 1 | 177894591 | G/T | 0.061853 | 0.012082 | 0.007326 | 0.024541 | -0.036951 | 0.022612 | 0.009644 | 0.012513 | 0.018975 | 0.025424 | -0.028734 | 0.023405 | 26.209 | No |
| rs7561317 | 2 | 644953 | G/A | 0.061172 | 0.012843 | -0.019888 | 0.025887 | 0.005432 | 0.024166 | 0.004797 | 0.013262 | 0.009186 | 0.026842 | 0.018595 | 0.025028 | 22.687 | No |
| rs10203386 | 2 | 25136866 | A/T | 0.051859 | 0.010142 | 0.006610 | 0.020477 | -0.047482 | 0.018550 | -0.000917 | 0.010520 | 0.011135 | 0.021217 | -0.027636 | 0.019210 | 26.146 | No |
| rs3933629 | 2 | 203766367 | C/T | 0.045931 | 0.010040 | -0.044683 | 0.020211 | -0.023105 | 0.018394 | -0.006427 | 0.010411 | -0.007766 | 0.020913 | -0.000077 | 0.019029 | 20.929 | No |
| rs4241978 | 4 | 54760517 | T/C | -0.061839 | 0.013361 | 0.066714 | 0.027036 | 0.064442 | 0.024873 | -0.017837 | 0.013825 | -0.001371 | 0.027966 | 0.046777 | 0.025730 | 21.421 | No |
| rs35599734 | 4 | 173534579 | G/A | 0.047069 | 0.009969 | -0.047943 | 0.019771 | -0.028542 | 0.018472 | 0.013358 | 0.010296 | -0.029451 | 0.020421 | 0.008442 | 0.019060 | 22.293 | No |
| rs2071464 | 6 | 32809076 | A/G | 0.047052 | 0.010073 | -0.043088 | 0.020326 | -0.028716 | 0.018581 | 0.013831 | 0.010445 | 0.023337 | 0.021078 | -0.035850 | 0.019244 | 21.819 | No |
| rs4724320 | 7 | 44815334 | T/A | 0.046919 | 0.010118 | -0.081197 | 0.020512 | 0.009025 | 0.018781 | 0.003534 | 0.010477 | -0.006485 | 0.021263 | 0.012744 | 0.019437 | 21.503 | No |
| rs112314569 | 7 | 154206311 | G/A | -0.177038 | 0.036590 | 0.219116 | 0.073479 | 0.083030 | 0.069124 | 0.063648 | 0.037532 | 0.009764 | 0.075887 | -0.142254 | 0.071329 | 23.410 | No |
| rs116175364 | 9 | 137007876 | A/G | 0.176075 | 0.035406 | -0.303843 | 0.073415 | -0.056947 | 0.068856 | 0.024364 | 0.036454 | -0.074574 | 0.075525 | 0.022257 | 0.070906 | 24.731 | No |
| rs73401311 | 11 | 6771625 | A/G | -0.092284 | 0.018586 | 0.075470 | 0.037747 | 0.090881 | 0.034803 | -0.031530 | 0.019256 | -0.015810 | 0.039053 | 0.070866 | 0.036085 | 24.654 | No |
| rs117231757 | 12 | 125046095 | A/G | 0.089869 | 0.019365 | -0.070823 | 0.038921 | -0.097334 | 0.036086 | 0.002270 | 0.020022 | -0.004359 | 0.040226 | -0.012733 | 0.037269 | 21.537 | No |
| rs17670298 | 13 | 55009998 | G/A | -0.053956 | 0.011637 | 0.063039 | 0.023657 | 0.037465 | 0.021710 | -0.012439 | 0.012060 | 0.000636 | 0.024468 | 0.011249 | 0.022416 | 21.498 | No |
| rs7990281 | 13 | 96952559 | C/T | 0.047617 | 0.010117 | -0.045476 | 0.020457 | -0.019055 | 0.018491 | 0.005046 | 0.010491 | -0.017841 | 0.021167 | -0.007105 | 0.019116 | 22.152 | No |
| rs12443420 | 15 | 73097404 | T/C | -0.079305 | 0.016270 | 0.129086 | 0.032937 | 0.021773 | 0.030535 | -0.016932 | 0.016813 | 0.011760 | 0.034040 | 0.016307 | 0.031564 | 23.759 | No |
| rs1421085 | 16 | 53800954 | C/T | 0.068191 | 0.009782 | 0.009072 | 0.020127 | 0.009757 | 0.018698 | 0.011527 | 0.010101 | 0.011934 | 0.020786 | -0.002923 | 0.019302 | 48.596 | Yes |
| rs590215 | 18 | 57904088 | T/C | 0.065511 | 0.011272 | -0.015672 | 0.023024 | -0.021261 | 0.021049 | 0.005753 | 0.011671 | -0.006975 | 0.023864 | -0.004812 | 0.021795 | 33.777 | Yes |
| rs17060047 | 18 | 74618715 | G/A | -0.151225 | 0.031587 | 0.083151 | 0.064943 | 0.229456 | 0.060902 | -0.018550 | 0.032517 | 0.021884 | 0.066954 | 0.022013 | 0.062731 | 22.921 | No |

### Cigarettes per day

**Table S109:** Cigarettes per day $\rightarrow$ Age at first birth (8 SNPs, 0 at the stricter selection threshold)

| | | | | Exposure | | | | | | Outcome | | | | | | | |
|---|---|---|---|---|---|---|---|---|---|---|---|---|---|---|---|---|---|
| SNP | Chr | Position (bp) | EA/OA | $\hat{\gamma}_o$ | SE | $\hat{\gamma}_f$ | SE | $\hat{\gamma}_m$ | SE | $\hat{\beta}_o$ | SE | $\hat{\beta}_f$ | SE | $\hat{\beta}_m$ | SE | $F$ | Strict |
| rs115931091 | 2 | 117993810 | T/C | -0.336581 | 0.063337 | 0.526638 | 0.134725 | 0.164670 | 0.119639 | -0.042577 | 0.052783 | 0.042300 | 0.111802 | 0.059106 | 0.103637 | 28.240 | No |
| rs2944271 | 7 | 57612133 | G/A | 0.100392 | 0.021293 | -0.102393 | 0.044517 | -0.071651 | 0.042363 | 0.006929 | 0.018315 | -0.067231 | 0.037595 | 0.058870 | 0.035051 | 22.229 | No |
| rs1429518 | 7 | 90992195 | T/A | -0.108336 | 0.021073 | 0.125087 | 0.044985 | 0.075270 | 0.041664 | 0.002336 | 0.018057 | 0.000998 | 0.037596 | -0.015218 | 0.034354 | 26.430 | No |
| rs2395022 | 7 | 98750379 | C/A | 0.224641 | 0.044266 | -0.137637 | 0.096466 | -0.274760 | 0.090036 | 0.019580 | 0.038831 | -0.032106 | 0.081252 | -0.025263 | 0.075447 | 25.754 | No |
| rs80153740 | 11 | 70798517 | G/C | -0.259603 | 0.051047 | 0.369010 | 0.104055 | 0.131712 | 0.097211 | 0.070720 | 0.043936 | -0.134540 | 0.091671 | -0.014205 | 0.087315 | 25.863 | No |
| rs28669908 | 15 | 78910267 | A/C | -0.110280 | 0.022686 | 0.021332 | 0.048757 | 0.034388 | 0.044233 | 0.030140 | 0.019450 | -0.078095 | 0.041743 | 0.017081 | 0.038278 | 23.631 | No |
| rs34901258 | 17 | 77696095 | T/C | -0.318227 | 0.062021 | 0.359269 | 0.127851 | 0.268561 | 0.116581 | -0.010320 | 0.053082 | 0.061505 | 0.112483 | -0.056115 | 0.100686 | 26.327 | No |
| rs117941804 | 20 | 13627319 | C/T | -0.203890 | 0.042428 | 0.225470 | 0.087451 | 0.185232 | 0.084820 | -0.025249 | 0.036586 | -0.029967 | 0.073949 | 0.054658 | 0.070364 | 23.093 | No |

**Table S110:** Cigarettes per day $\rightarrow$ Age at menarche (8 SNPs, 0 at the stricter selection threshold)

| | | | | Exposure | | | | | | Outcome | | | | | | | |
|---|---|---|---|---|---|---|---|---|---|---|---|---|---|---|---|---|---|
| SNP | Chr | Position (bp) | EA/OA | $\hat{\gamma}_o$ | SE | $\hat{\gamma}_f$ | SE | $\hat{\gamma}_m$ | SE | $\hat{\beta}_o$ | SE | $\hat{\beta}_f$ | SE | $\hat{\beta}_m$ | SE | $F$ | Strict |
| rs115931091 | 2 | 117993810 | T/C | -0.336581 | 0.063337 | 0.526638 | 0.134725 | 0.164670 | 0.119639 | 0.102251 | 0.044655 | 0.052860 | 0.089974 | -0.222622 | 0.085612 | 28.240 | No |
| rs2944271 | 7 | 57612133 | G/A | 0.100392 | 0.021293 | -0.102393 | 0.044517 | -0.071651 | 0.042363 | -0.001101 | 0.015692 | -0.015743 | 0.031110 | 0.019435 | 0.029000 | 22.229 | No |
| rs1429518 | 7 | 90992195 | T/A | -0.108336 | 0.021073 | 0.125087 | 0.044985 | 0.075270 | 0.041664 | 0.015477 | 0.015526 | 0.009974 | 0.030885 | -0.031245 | 0.028039 | 26.430 | No |
| rs2395022 | 7 | 98750379 | C/A | 0.224641 | 0.044266 | -0.137637 | 0.096466 | -0.274760 | 0.090036 | -0.046593 | 0.032869 | 0.099680 | 0.065140 | -0.023744 | 0.060974 | 25.754 | No |
| rs80153740 | 11 | 70798517 | G/C | -0.259603 | 0.051047 | 0.369010 | 0.104055 | 0.131712 | 0.097211 | -0.024949 | 0.037917 | 0.038260 | 0.072466 | 0.003392 | 0.068300 | 25.863 | No |
| rs28669908 | 15 | 78910267 | A/C | -0.110280 | 0.022686 | 0.021332 | 0.048757 | 0.034388 | 0.044233 | 0.016855 | 0.016701 | -0.015632 | 0.033575 | -0.001632 | 0.030926 | 23.631 | No |
| rs34901258 | 17 | 77696095 | T/C | -0.318227 | 0.062021 | 0.359269 | 0.127851 | 0.268561 | 0.116581 | -0.019635 | 0.044901 | 0.003553 | 0.088980 | 0.039333 | 0.079636 | 26.327 | No |
| rs117941804 | 20 | 13627319 | C/T | -0.203890 | 0.042428 | 0.225470 | 0.087451 | 0.185232 | 0.084820 | -0.002233 | 0.031157 | -0.064464 | 0.060029 | 0.069459 | 0.056398 | 23.093 | No |

**Table S111:** Cigarettes per day $\rightarrow$ Asthma (8 SNPs, 0 at the stricter selection threshold)

| | | | | Exposure | | | | | | Outcome | | | | | | | |
|---|---|---|---|---|---|---|---|---|---|---|---|---|---|---|---|---|---|
| SNP | Chr | Position (bp) | EA/OA | $\hat{\gamma}_o$ | SE | $\hat{\gamma}_f$ | SE | $\hat{\gamma}_m$ | SE | $\hat{\beta}_o$ | SE | $\hat{\beta}_f$ | SE | $\hat{\beta}_m$ | SE | $F$ | Strict |
| rs115931091 | 2 | 117993810 | T/C | -0.336581 | 0.063337 | 0.526638 | 0.134725 | 0.164670 | 0.119639 | -0.001300 | 0.012696 | 0.015011 | 0.026125 | -0.016087 | 0.024880 | 28.240 | No |
| rs2944271 | 7 | 57612133 | G/A | 0.100392 | 0.021293 | -0.102393 | 0.044517 | -0.071651 | 0.042363 | -0.006120 | 0.004428 | 0.003329 | 0.008863 | 0.006143 | 0.008288 | 22.229 | No |
| rs1429518 | 7 | 90992195 | T/A | -0.108336 | 0.021073 | 0.125087 | 0.044985 | 0.075270 | 0.041664 | -0.000225 | 0.004416 | -0.004651 | 0.008833 | 0.008942 | 0.008078 | 26.430 | No |
| rs2395022 | 7 | 98750379 | C/A | 0.224641 | 0.044266 | -0.137637 | 0.096466 | -0.274760 | 0.090036 | -0.008766 | 0.009169 | 0.022825 | 0.018511 | -0.013555 | 0.017187 | 25.754 | No |
| rs80153740 | 11 | 70798517 | G/C | -0.259603 | 0.051047 | 0.369010 | 0.104055 | 0.131712 | 0.097211 | 0.002040 | 0.010617 | -0.059829 | 0.020977 | 0.052691 | 0.019441 | 25.863 | No |
| rs28669908 | 15 | 78910267 | A/C | -0.110280 | 0.022686 | 0.021332 | 0.048757 | 0.034388 | 0.044233 | 0.005541 | 0.004698 | -0.013183 | 0.009463 | 0.005890 | 0.008681 | 23.631 | No |
| rs34901258 | 17 | 77696095 | T/C | -0.318227 | 0.062021 | 0.359269 | 0.127851 | 0.268561 | 0.116581 | -0.004388 | 0.012697 | 0.032050 | 0.025058 | -0.029540 | 0.023149 | 26.327 | No |
| rs117941804 | 20 | 13627319 | C/T | -0.203890 | 0.042428 | 0.225470 | 0.087451 | 0.185232 | 0.084820 | -0.008492 | 0.008835 | 0.019979 | 0.017130 | -0.004453 | 0.016298 | 23.093 | No |

**Table S112:** Cigarettes per day → BMI (8 SNPs, 0 at the stricter selection threshold)

| | | | | Exposure | | | | | | Outcome | | | | | | | |
|---|---|---|---|---|---|---|---|---|---|---|---|---|---|---|---|---|---|
| SNP | Chr | Position (bp) | EA/OA | $\hat{\gamma}_o$ | SE | $\hat{\gamma}_f$ | SE | $\hat{\gamma}_m$ | SE | $\hat{\beta}_o$ | SE | $\hat{\beta}_f$ | SE | $\hat{\beta}_m$ | SE | $F$ | Strict |
| rs115931091 | 2 | 117993810 | T/C | -0.336581 | 0.063337 | 0.526638 | 0.134725 | 0.164670 | 0.119639 | -0.034990 | 0.032927 | 0.078157 | 0.068411 | 0.005271 | 0.065132 | 28.240 | No |
| rs2944271 | 7 | 57612133 | G/A | 0.100392 | 0.021293 | -0.102393 | 0.044517 | -0.071651 | 0.042363 | -0.009759 | 0.011495 | 0.034488 | 0.023170 | -0.015409 | 0.021722 | 22.229 | No |
| rs1429518 | 7 | 90992195 | T/A | -0.108336 | 0.021073 | 0.125087 | 0.044985 | 0.075270 | 0.041664 | -0.011073 | 0.011389 | 0.013549 | 0.023018 | -0.000409 | 0.021097 | 26.430 | No |
| rs2395022 | 7 | 98750379 | C/A | 0.224641 | 0.044266 | -0.137637 | 0.096466 | -0.274760 | 0.090036 | 0.020802 | 0.023866 | -0.009388 | 0.048422 | 0.010748 | 0.045018 | 25.754 | No |
| rs80153740 | 11 | 70798517 | G/C | -0.259603 | 0.051047 | 0.369010 | 0.104055 | 0.131712 | 0.097211 | -0.029951 | 0.027564 | 0.070468 | 0.055031 | 0.014643 | 0.051075 | 25.863 | No |
| rs28669908 | 15 | 78910267 | A/C | -0.110280 | 0.022686 | 0.021332 | 0.048757 | 0.034388 | 0.044233 | 0.007970 | 0.012129 | -0.016992 | 0.024655 | -0.002467 | 0.022676 | 23.631 | No |
| rs34901258 | 17 | 77696095 | T/C | -0.318227 | 0.062021 | 0.359269 | 0.127851 | 0.268561 | 0.116581 | -0.025347 | 0.032954 | 0.003416 | 0.065613 | 0.041805 | 0.060596 | 26.327 | No |
| rs117941804 | 20 | 13627319 | C/T | -0.203890 | 0.042428 | 0.225470 | 0.087451 | 0.185232 | 0.084820 | 0.019916 | 0.022983 | -0.056100 | 0.044763 | 0.023742 | 0.042658 | 23.093 | No |

**Table S113:** Cigarettes per day → Cognitive performance (8 SNPs, 0 at the stricter selection threshold)

| | | | | Exposure | | | | | | Outcome | | | | | | | |
|---|---|---|---|---|---|---|---|---|---|---|---|---|---|---|---|---|---|
| SNP | Chr | Position (bp) | EA/OA | $\hat{\gamma}_o$ | SE | $\hat{\gamma}_f$ | SE | $\hat{\gamma}_m$ | SE | $\hat{\beta}_o$ | SE | $\hat{\beta}_f$ | SE | $\hat{\beta}_m$ | SE | $F$ | Strict |
| rs115931091 | 2 | 117993810 | T/C | -0.336581 | 0.063337 | 0.526638 | 0.134725 | 0.164670 | 0.119639 | 0.053075 | 0.053308 | -0.170282 | 0.109737 | 0.059911 | 0.099874 | 28.240 | No |
| rs2944271 | 7 | 57612133 | G/A | 0.100392 | 0.021293 | -0.102393 | 0.044517 | -0.071651 | 0.042363 | 0.040939 | 0.018757 | -0.056091 | 0.036968 | -0.005170 | 0.035187 | 22.229 | No |
| rs1429518 | 7 | 90992195 | T/A | -0.108336 | 0.021073 | 0.125087 | 0.044985 | 0.075270 | 0.041664 | 0.003994 | 0.018437 | -0.012767 | 0.035710 | 0.013197 | 0.032998 | 26.430 | No |
| rs2395022 | 7 | 98750379 | C/A | 0.224641 | 0.044266 | -0.137637 | 0.096466 | -0.274760 | 0.090036 | -0.007066 | 0.038664 | -0.023492 | 0.080194 | 0.027218 | 0.075335 | 25.754 | No |
| rs80153740 | 11 | 70798517 | G/C | -0.259603 | 0.051047 | 0.369010 | 0.104055 | 0.131712 | 0.097211 | 0.007974 | 0.043749 | -0.117618 | 0.085986 | 0.129768 | 0.081232 | 25.863 | No |
| rs28669908 | 15 | 78910267 | A/C | -0.110280 | 0.022686 | 0.021332 | 0.048757 | 0.034388 | 0.044233 | 0.018805 | 0.019525 | -0.074869 | 0.038596 | 0.028978 | 0.035824 | 23.631 | No |
| rs34901258 | 17 | 77696095 | T/C | -0.318227 | 0.062021 | 0.359269 | 0.127851 | 0.268561 | 0.116581 | -0.073719 | 0.055764 | -0.000126 | 0.109524 | 0.125550 | 0.093914 | 26.327 | No |
| rs117941804 | 20 | 13627319 | C/T | -0.203890 | 0.042428 | 0.225470 | 0.087451 | 0.185232 | 0.084820 | 0.001933 | 0.036768 | -0.117250 | 0.068126 | 0.140093 | 0.067677 | 23.093 | No |

**Table S114:** Cigarettes per day → Depressive symptoms (8 SNPs, 0 at the stricter selection threshold)

| | | | | Exposure | | | | | | Outcome | | | | | | | |
|---|---|---|---|---|---|---|---|---|---|---|---|---|---|---|---|---|---|
| SNP | Chr | Position (bp) | EA/OA | $\hat{\gamma}_o$ | SE | $\hat{\gamma}_f$ | SE | $\hat{\gamma}_m$ | SE | $\hat{\beta}_o$ | SE | $\hat{\beta}_f$ | SE | $\hat{\beta}_m$ | SE | $F$ | Strict |
| rs115931091 | 2 | 117993810 | T/C | -0.336581 | 0.063337 | 0.526638 | 0.134725 | 0.164670 | 0.119639 | -0.005642 | 0.035228 | -0.079271 | 0.072781 | 0.097485 | 0.069186 | 28.240 | No |
| rs2944271 | 7 | 57612133 | G/A | 0.100392 | 0.021293 | -0.102393 | 0.044517 | -0.071651 | 0.042363 | -0.017687 | 0.012300 | 0.032818 | 0.024612 | -0.004503 | 0.023026 | 22.229 | No |
| rs1429518 | 7 | 90992195 | T/A | -0.108336 | 0.021073 | 0.125087 | 0.044985 | 0.075270 | 0.041664 | 0.001377 | 0.012279 | -0.025191 | 0.024556 | 0.026416 | 0.022449 | 26.430 | No |
| rs2395022 | 7 | 98750379 | C/A | 0.224641 | 0.044266 | -0.137637 | 0.096466 | -0.274760 | 0.090036 | -0.000176 | 0.025434 | -0.065714 | 0.051500 | 0.059709 | 0.048040 | 25.754 | No |
| rs80153740 | 11 | 70798517 | G/C | -0.259603 | 0.051047 | 0.369010 | 0.104055 | 0.131712 | 0.097211 | 0.020608 | 0.029612 | -0.088936 | 0.058830 | 0.039313 | 0.054037 | 25.863 | No |
| rs28669908 | 15 | 78910267 | A/C | -0.110280 | 0.022686 | 0.021332 | 0.048757 | 0.034388 | 0.044233 | 0.005873 | 0.013050 | -0.025812 | 0.026226 | 0.009950 | 0.024111 | 23.631 | No |
| rs34901258 | 17 | 77696095 | T/C | -0.318227 | 0.062021 | 0.359269 | 0.127851 | 0.268561 | 0.116581 | 0.036805 | 0.035575 | -0.031885 | 0.070293 | -0.055709 | 0.064397 | 26.327 | No |
| rs117941804 | 20 | 13627319 | C/T | -0.203890 | 0.042428 | 0.225470 | 0.087451 | 0.185232 | 0.084820 | 0.015169 | 0.024698 | 0.040635 | 0.047606 | -0.077003 | 0.044986 | 23.093 | No |

**Table S115:** Cigarettes per day $\rightarrow$ Diastolic blood pressure (8 SNPs, 0 at the stricter selection threshold)

| | | | | Exposure | | | | | | Outcome | | | | | | | |
|---|---|---|---|---|---|---|---|---|---|---|---|---|---|---|---|---|---|
| SNP | Chr | Position (bp) | EA/OA | $\hat{\gamma}_o$ | SE | $\hat{\gamma}_f$ | SE | $\hat{\gamma}_m$ | SE | $\hat{\beta}_o$ | SE | $\hat{\beta}_f$ | SE | $\hat{\beta}_m$ | SE | $F$ | Strict |
| rs115931091 | 2 | 117993810 | T/C | -0.336581 | 0.063337 | 0.526638 | 0.134725 | 0.164670 | 0.119639 | 0.032160 | 0.034080 | -0.064726 | 0.070804 | -0.021902 | 0.067481 | 28.240 | No |
| rs2944271 | 7 | 57612133 | G/A | 0.100392 | 0.021293 | -0.102393 | 0.044517 | -0.071651 | 0.042363 | -0.009825 | 0.011878 | 0.025854 | 0.024039 | -0.014052 | 0.022520 | 22.229 | No |
| rs1429518 | 7 | 90992195 | T/A | -0.108336 | 0.021073 | 0.125087 | 0.044985 | 0.075270 | 0.041664 | 0.003094 | 0.011796 | 0.011059 | 0.023925 | -0.020416 | 0.021924 | 26.430 | No |
| rs2395022 | 7 | 98750379 | C/A | 0.224641 | 0.044266 | -0.137637 | 0.096466 | -0.274760 | 0.090036 | 0.018091 | 0.024607 | 0.060290 | 0.050219 | -0.071371 | 0.046656 | 25.754 | No |
| rs80153740 | 11 | 70798517 | G/C | -0.259603 | 0.051047 | 0.369010 | 0.104055 | 0.131712 | 0.097211 | -0.017308 | 0.028511 | -0.011928 | 0.056906 | 0.062933 | 0.052769 | 25.863 | No |
| rs28669908 | 15 | 78910267 | A/C | -0.110280 | 0.022686 | 0.021332 | 0.048757 | 0.034388 | 0.044233 | 0.011473 | 0.012560 | -0.033120 | 0.025598 | 0.003819 | 0.023545 | 23.631 | No |
| rs34901258 | 17 | 77696095 | T/C | -0.318227 | 0.062021 | 0.359269 | 0.127851 | 0.268561 | 0.116581 | 0.004653 | 0.034069 | -0.055961 | 0.067799 | 0.048356 | 0.062672 | 26.327 | No |
| rs117941804 | 20 | 13627319 | C/T | -0.203890 | 0.042428 | 0.225470 | 0.087451 | 0.185232 | 0.084820 | -0.002929 | 0.023683 | 0.018347 | 0.046454 | -0.017318 | 0.044201 | 23.093 | No |

**Table S116:** Cigarettes per day $\rightarrow$ Drinks per week (8 SNPs, 0 at the stricter selection threshold)

| | | | | Exposure | | | | | | Outcome | | | | | | | |
|---|---|---|---|---|---|---|---|---|---|---|---|---|---|---|---|---|---|
| SNP | Chr | Position (bp) | EA/OA | $\hat{\gamma}_o$ | SE | $\hat{\gamma}_f$ | SE | $\hat{\gamma}_m$ | SE | $\hat{\beta}_o$ | SE | $\hat{\beta}_f$ | SE | $\hat{\beta}_m$ | SE | $F$ | Strict |
| rs115931091 | 2 | 117993810 | T/C | -0.336581 | 0.063337 | 0.526638 | 0.134725 | 0.164670 | 0.119639 | 0.038575 | 0.059198 | -0.029665 | 0.115517 | -0.071370 | 0.112193 | 28.240 | No |
| rs2944271 | 7 | 57612133 | G/A | 0.100392 | 0.021293 | -0.102393 | 0.044517 | -0.071651 | 0.042363 | 0.007236 | 0.021021 | 0.009159 | 0.042933 | -0.014733 | 0.040635 | 22.229 | No |
| rs1429518 | 7 | 90992195 | T/A | -0.108336 | 0.021073 | 0.125087 | 0.044985 | 0.075270 | 0.041664 | -0.003535 | 0.020818 | 0.055900 | 0.041276 | -0.044036 | 0.038133 | 26.430 | No |
| rs2395022 | 7 | 98750379 | C/A | 0.224641 | 0.044266 | -0.137637 | 0.096466 | -0.274760 | 0.090036 | -0.061756 | 0.042999 | 0.224001 | 0.084117 | -0.034083 | 0.079658 | 25.754 | No |
| rs80153740 | 11 | 70798517 | G/C | -0.259603 | 0.051047 | 0.369010 | 0.104055 | 0.131712 | 0.097211 | -0.034889 | 0.049215 | 0.044304 | 0.098000 | 0.068651 | 0.093138 | 25.863 | No |
| rs28669908 | 15 | 78910267 | A/C | -0.110280 | 0.022686 | 0.021332 | 0.048757 | 0.034388 | 0.044233 | -0.029711 | 0.022177 | 0.062230 | 0.044017 | 0.005805 | 0.040175 | 23.631 | No |
| rs34901258 | 17 | 77696095 | T/C | -0.318227 | 0.062021 | 0.359269 | 0.127851 | 0.268561 | 0.116581 | 0.059927 | 0.059994 | 0.042557 | 0.117957 | -0.164064 | 0.112020 | 26.327 | No |
| rs117941804 | 20 | 13627319 | C/T | -0.203890 | 0.042428 | 0.225470 | 0.087451 | 0.185232 | 0.084820 | 0.007786 | 0.040796 | -0.003416 | 0.082441 | -0.042333 | 0.077609 | 23.093 | No |

**Table S117:** Cigarettes per day $\rightarrow$ Eczema (8 SNPs, 0 at the stricter selection threshold)

| | | | | Exposure | | | | | | Outcome | | | | | | | |
|---|---|---|---|---|---|---|---|---|---|---|---|---|---|---|---|---|---|
| SNP | Chr | Position (bp) | EA/OA | $\hat{\gamma}_o$ | SE | $\hat{\gamma}_f$ | SE | $\hat{\gamma}_m$ | SE | $\hat{\beta}_o$ | SE | $\hat{\beta}_f$ | SE | $\hat{\beta}_m$ | SE | $F$ | Strict |
| rs115931091 | 2 | 117993810 | T/C | -0.336581 | 0.063337 | 0.526638 | 0.134725 | 0.164670 | 0.119639 | 0.001173 | 0.006272 | -0.034368 | 0.012891 | 0.032765 | 0.012340 | 28.240 | No |
| rs2944271 | 7 | 57612133 | G/A | 0.100392 | 0.021293 | -0.102393 | 0.044517 | -0.071651 | 0.042363 | -0.000573 | 0.002199 | 0.006683 | 0.004409 | -0.003882 | 0.004117 | 22.229 | No |
| rs1429518 | 7 | 90992195 | T/A | -0.108336 | 0.021073 | 0.125087 | 0.044985 | 0.075270 | 0.041664 | -0.001104 | 0.002197 | 0.005580 | 0.004399 | -0.002746 | 0.004018 | 26.430 | No |
| rs2395022 | 7 | 98750379 | C/A | 0.224641 | 0.044266 | -0.137637 | 0.096466 | -0.274760 | 0.090036 | 0.001861 | 0.004551 | 0.000006 | 0.009147 | -0.004293 | 0.008431 | 25.754 | No |
| rs80153740 | 11 | 70798517 | G/C | -0.259603 | 0.051047 | 0.369010 | 0.104055 | 0.131712 | 0.097211 | -0.006707 | 0.005273 | 0.019624 | 0.010443 | -0.005812 | 0.009639 | 25.863 | No |
| rs28669908 | 15 | 78910267 | A/C | -0.110280 | 0.022686 | 0.021332 | 0.048757 | 0.034388 | 0.044233 | 0.001830 | 0.002332 | 0.004721 | 0.004716 | -0.006028 | 0.004310 | 23.631 | No |
| rs34901258 | 17 | 77696095 | T/C | -0.318227 | 0.062021 | 0.359269 | 0.127851 | 0.268561 | 0.116581 | 0.001869 | 0.006319 | -0.008766 | 0.012481 | 0.000264 | 0.011492 | 26.327 | No |
| rs117941804 | 20 | 13627319 | C/T | -0.203890 | 0.042428 | 0.225470 | 0.087451 | 0.185232 | 0.084820 | -0.002119 | 0.004391 | -0.004094 | 0.008451 | 0.007747 | 0.008015 | 23.093 | No |

**Table S118:** Cigarettes per day $\rightarrow$ Educational attainment (8 SNPs, 0 at the stricter selection threshold)

| | | | | Exposure | | | | | | Outcome | | | | | | | |
|---|---|---|---|---|---|---|---|---|---|---|---|---|---|---|---|---|---|
| SNP | Chr | Position (bp) | EA/OA | $\hat{\gamma}_o$ | SE | $\hat{\gamma}_f$ | SE | $\hat{\gamma}_m$ | SE | $\hat{\beta}_o$ | SE | $\hat{\beta}_f$ | SE | $\hat{\beta}_m$ | SE | $F$ | Strict |
| rs115931091 | 2 | 117993810 | T/C | -0.336581 | 0.063337 | 0.526638 | 0.134725 | 0.164670 | 0.119639 | 0.038728 | 0.031322 | -0.014157 | 0.063880 | -0.065468 | 0.060898 | 28.240 | No |
| rs2944271 | 7 | 57612133 | G/A | 0.100392 | 0.021293 | -0.102393 | 0.044517 | -0.071651 | 0.042363 | 0.005206 | 0.010905 | -0.011966 | 0.021746 | 0.007018 | 0.020427 | 22.229 | No |
| rs1429518 | 7 | 90992195 | T/A | -0.108336 | 0.021073 | 0.125087 | 0.044985 | 0.075270 | 0.041664 | -0.002319 | 0.010771 | -0.025585 | 0.021568 | 0.029105 | 0.019833 | 26.430 | No |
| rs2395022 | 7 | 98750379 | C/A | 0.224641 | 0.044266 | -0.137637 | 0.096466 | -0.274760 | 0.090036 | 0.020007 | 0.022624 | -0.000373 | 0.045498 | 0.001487 | 0.042313 | 25.754 | No |
| rs80153740 | 11 | 70798517 | G/C | -0.259603 | 0.051047 | 0.369010 | 0.104055 | 0.131712 | 0.097211 | 0.025488 | 0.026195 | -0.016234 | 0.051605 | -0.016864 | 0.047899 | 25.863 | No |
| rs28669908 | 15 | 78910267 | A/C | -0.110280 | 0.022686 | 0.021332 | 0.048757 | 0.034388 | 0.044233 | -0.019760 | 0.011465 | 0.031316 | 0.023099 | 0.012096 | 0.021290 | 23.631 | No |
| rs34901258 | 17 | 77696095 | T/C | -0.318227 | 0.062021 | 0.359269 | 0.127851 | 0.268561 | 0.116581 | -0.035508 | 0.031242 | -0.075654 | 0.061361 | 0.101935 | 0.056760 | 26.327 | No |
| rs117941804 | 20 | 13627319 | C/T | -0.203890 | 0.042428 | 0.225470 | 0.087451 | 0.185232 | 0.084820 | 0.020339 | 0.021797 | -0.032565 | 0.042043 | -0.004444 | 0.040151 | 23.093 | No |

**Table S119:** Cigarettes per day $\rightarrow$ Ever smoked (8 SNPs, 0 at the stricter selection threshold)

| | | | | Exposure | | | | | | Outcome | | | | | | | |
|---|---|---|---|---|---|---|---|---|---|---|---|---|---|---|---|---|---|
| SNP | Chr | Position (bp) | EA/OA | $\hat{\gamma}_o$ | SE | $\hat{\gamma}_f$ | SE | $\hat{\gamma}_m$ | SE | $\hat{\beta}_o$ | SE | $\hat{\beta}_f$ | SE | $\hat{\beta}_m$ | SE | $F$ | Strict |
| rs115931091 | 2 | 117993810 | T/C | -0.336581 | 0.063337 | 0.526638 | 0.134725 | 0.164670 | 0.119639 | 0.022119 | 0.016730 | -0.084844 | 0.034930 | 0.036692 | 0.033260 | 28.240 | No |
| rs2944271 | 7 | 57612133 | G/A | 0.100392 | 0.021293 | -0.102393 | 0.044517 | -0.071651 | 0.042363 | -0.005623 | 0.005839 | 0.029853 | 0.011822 | -0.020709 | 0.011069 | 22.229 | No |
| rs1429518 | 7 | 90992195 | T/A | -0.108336 | 0.021073 | 0.125087 | 0.044985 | 0.075270 | 0.041664 | 0.003110 | 0.005800 | -0.014480 | 0.011752 | 0.006339 | 0.010759 | 26.430 | No |
| rs2395022 | 7 | 98750379 | C/A | 0.224641 | 0.044266 | -0.137637 | 0.096466 | -0.274760 | 0.090036 | 0.015540 | 0.012141 | -0.002270 | 0.024686 | -0.012865 | 0.022962 | 25.754 | No |
| rs80153740 | 11 | 70798517 | G/C | -0.259603 | 0.051047 | 0.369010 | 0.104055 | 0.131712 | 0.097211 | -0.004316 | 0.014008 | 0.028544 | 0.027998 | -0.018749 | 0.026014 | 25.863 | No |
| rs28669908 | 15 | 78910267 | A/C | -0.110280 | 0.022686 | 0.021332 | 0.048757 | 0.034388 | 0.044233 | -0.004327 | 0.006181 | -0.004862 | 0.012598 | 0.012670 | 0.011571 | 23.631 | No |
| rs34901258 | 17 | 77696095 | T/C | -0.318227 | 0.062021 | 0.359269 | 0.127851 | 0.268561 | 0.116581 | 0.023305 | 0.016748 | -0.023366 | 0.033435 | -0.012326 | 0.030877 | 26.327 | No |
| rs117941804 | 20 | 13627319 | C/T | -0.203890 | 0.042428 | 0.225470 | 0.087451 | 0.185232 | 0.084820 | 0.002715 | 0.011679 | 0.006197 | 0.022880 | -0.010827 | 0.021785 | 23.093 | No |

**Table S120:** Cigarettes per day $\rightarrow$ Ever used cannabis (8 SNPs, 0 at the stricter selection threshold)

| | | | | Exposure | | | | | | Outcome | | | | | | | |
|---|---|---|---|---|---|---|---|---|---|---|---|---|---|---|---|---|---|
| SNP | Chr | Position (bp) | EA/OA | $\hat{\gamma}_o$ | SE | $\hat{\gamma}_f$ | SE | $\hat{\gamma}_m$ | SE | $\hat{\beta}_o$ | SE | $\hat{\beta}_f$ | SE | $\hat{\beta}_m$ | SE | $F$ | Strict |
| rs115931091 | 2 | 117993810 | T/C | -0.336581 | 0.063337 | 0.526638 | 0.134725 | 0.164670 | 0.119639 | -0.004337 | 0.023103 | -0.001495 | 0.045216 | 0.006423 | 0.043905 | 28.240 | No |
| rs2944271 | 7 | 57612133 | G/A | 0.100392 | 0.021293 | -0.102393 | 0.044517 | -0.071651 | 0.042363 | 0.004660 | 0.008201 | 0.000474 | 0.016808 | -0.011743 | 0.015905 | 22.229 | No |
| rs1429518 | 7 | 90992195 | T/A | -0.108336 | 0.021073 | 0.125087 | 0.044985 | 0.075270 | 0.041664 | -0.003887 | 0.008114 | -0.000330 | 0.016160 | 0.002936 | 0.014940 | 26.430 | No |
| rs2395022 | 7 | 98750379 | C/A | 0.224641 | 0.044266 | -0.137637 | 0.096466 | -0.274760 | 0.090036 | -0.012739 | 0.016777 | 0.056684 | 0.032952 | 0.001304 | 0.031207 | 25.754 | No |
| rs80153740 | 11 | 70798517 | G/C | -0.259603 | 0.051047 | 0.369010 | 0.104055 | 0.131712 | 0.097211 | 0.017064 | 0.019198 | -0.004199 | 0.038369 | -0.019352 | 0.036472 | 25.863 | No |
| rs28669908 | 15 | 78910267 | A/C | -0.110280 | 0.022686 | 0.021332 | 0.048757 | 0.034388 | 0.044233 | 0.004446 | 0.008647 | -0.001558 | 0.017215 | -0.004060 | 0.015720 | 23.631 | No |
| rs34901258 | 17 | 77696095 | T/C | -0.318227 | 0.062021 | 0.359269 | 0.127851 | 0.268561 | 0.116581 | 0.030240 | 0.023406 | 0.038902 | 0.046152 | -0.088049 | 0.043827 | 26.327 | No |
| rs117941804 | 20 | 13627319 | C/T | -0.203890 | 0.042428 | 0.225470 | 0.087451 | 0.185232 | 0.084820 | -0.020787 | 0.015899 | -0.002819 | 0.032247 | 0.040466 | 0.030364 | 23.093 | No |

**Table S121:** Cigarettes per day $\rightarrow$ $FEV_1$ (8 SNPs, 0 at the stricter selection threshold)

| | | | | Exposure | | | | | | Outcome | | | | | | | |
|---|---|---|---|---|---|---|---|---|---|---|---|---|---|---|---|---|---|
| SNP | Chr | Position (bp) | EA/OA | $\hat{\gamma}_o$ | SE | $\hat{\gamma}_f$ | SE | $\hat{\gamma}_m$ | SE | $\hat{\beta}_o$ | SE | $\hat{\beta}_f$ | SE | $\hat{\beta}_m$ | SE | $F$ | Strict |
| rs115931091 | 2 | 117993810 | T/C | -0.336581 | 0.063337 | 0.526638 | 0.134725 | 0.164670 | 0.119639 | 0.013302 | 0.031556 | 0.007287 | 0.065294 | -0.030376 | 0.061654 | 28.240 | No |
| rs2944271 | 7 | 57612133 | G/A | 0.100392 | 0.021293 | -0.102393 | 0.044517 | -0.071651 | 0.042363 | 0.001604 | 0.011040 | 0.008673 | 0.022129 | -0.011102 | 0.020676 | 22.229 | No |
| rs1429518 | 7 | 90992195 | T/A | -0.108336 | 0.021073 | 0.125087 | 0.044985 | 0.075270 | 0.041664 | 0.006125 | 0.010959 | -0.040031 | 0.021912 | 0.036140 | 0.020090 | 26.430 | No |
| rs2395022 | 7 | 98750379 | C/A | 0.224641 | 0.044266 | -0.137637 | 0.096466 | -0.274760 | 0.090036 | -0.083116 | 0.022930 | 0.091885 | 0.046393 | 0.059784 | 0.042992 | 25.754 | No |
| rs80153740 | 11 | 70798517 | G/C | -0.259603 | 0.051047 | 0.369010 | 0.104055 | 0.131712 | 0.097211 | 0.017117 | 0.026379 | -0.060302 | 0.052505 | 0.022491 | 0.049009 | 25.863 | No |
| rs28669908 | 15 | 78910267 | A/C | -0.110280 | 0.022686 | 0.021332 | 0.048757 | 0.034388 | 0.044233 | 0.011932 | 0.011714 | 0.029716 | 0.023609 | -0.030954 | 0.021640 | 23.631 | No |
| rs34901258 | 17 | 77696095 | T/C | -0.318227 | 0.062021 | 0.359269 | 0.127851 | 0.268561 | 0.116581 | -0.021484 | 0.031346 | 0.157371 | 0.061939 | -0.092243 | 0.057260 | 26.327 | No |
| rs117941804 | 20 | 13627319 | C/T | -0.203890 | 0.042428 | 0.225470 | 0.087451 | 0.185232 | 0.084820 | 0.022351 | 0.022030 | -0.008658 | 0.042530 | -0.041072 | 0.040437 | 23.093 | No |

**Table S122:** Cigarettes per day $\rightarrow$ Hay fever (8 SNPs, 0 at the stricter selection threshold)

| | | | | Exposure | | | | | | Outcome | | | | | | | |
|---|---|---|---|---|---|---|---|---|---|---|---|---|---|---|---|---|---|
| SNP | Chr | Position (bp) | EA/OA | $\hat{\gamma}_o$ | SE | $\hat{\gamma}_f$ | SE | $\hat{\gamma}_m$ | SE | $\hat{\beta}_o$ | SE | $\hat{\beta}_f$ | SE | $\hat{\beta}_m$ | SE | $F$ | Strict |
| rs115931091 | 2 | 117993810 | T/C | -0.336581 | 0.063337 | 0.526638 | 0.134725 | 0.164670 | 0.119639 | -0.017325 | 0.013688 | -0.003292 | 0.029221 | 0.041572 | 0.027833 | 28.240 | No |
| rs2944271 | 7 | 57612133 | G/A | 0.100392 | 0.021293 | -0.102393 | 0.044517 | -0.071651 | 0.042363 | 0.003105 | 0.004800 | -0.006813 | 0.009769 | 0.001047 | 0.009184 | 22.229 | No |
| rs1429518 | 7 | 90992195 | T/A | -0.108336 | 0.021073 | 0.125087 | 0.044985 | 0.075270 | 0.041664 | -0.003103 | 0.004780 | 0.007362 | 0.009749 | -0.003405 | 0.008956 | 26.430 | No |
| rs2395022 | 7 | 98750379 | C/A | 0.224641 | 0.044266 | -0.137637 | 0.096466 | -0.274760 | 0.090036 | -0.010771 | 0.009872 | -0.009700 | 0.020449 | 0.031288 | 0.019083 | 25.754 | No |
| rs80153740 | 11 | 70798517 | G/C | -0.259603 | 0.051047 | 0.369010 | 0.104055 | 0.131712 | 0.097211 | -0.008393 | 0.011520 | -0.013945 | 0.023204 | 0.027921 | 0.021494 | 25.863 | No |
| rs28669908 | 15 | 78910267 | A/C | -0.110280 | 0.022686 | 0.021332 | 0.048757 | 0.034388 | 0.044233 | 0.001331 | 0.005094 | 0.012066 | 0.010452 | -0.011660 | 0.009664 | 23.631 | No |
| rs34901258 | 17 | 77696095 | T/C | -0.318227 | 0.062021 | 0.359269 | 0.127851 | 0.268561 | 0.116581 | 0.014020 | 0.013588 | -0.007452 | 0.027302 | -0.008898 | 0.025443 | 26.327 | No |
| rs117941804 | 20 | 13627319 | C/T | -0.203890 | 0.042428 | 0.225470 | 0.087451 | 0.185232 | 0.084820 | 0.011902 | 0.009582 | -0.018276 | 0.018971 | -0.002346 | 0.018013 | 23.093 | No |

**Table S123:** Cigarettes per day $\rightarrow$ HDL cholesterol (8 SNPs, 0 at the stricter selection threshold)

| | | | | Exposure | | | | | | Outcome | | | | | | | |
|---|---|---|---|---|---|---|---|---|---|---|---|---|---|---|---|---|---|
| SNP | Chr | Position (bp) | EA/OA | $\hat{\gamma}_o$ | SE | $\hat{\gamma}_f$ | SE | $\hat{\gamma}_m$ | SE | $\hat{\beta}_o$ | SE | $\hat{\beta}_f$ | SE | $\hat{\beta}_m$ | SE | $F$ | Strict |
| rs115931091 | 2 | 117993810 | T/C | -0.336581 | 0.063337 | 0.526638 | 0.134725 | 0.164670 | 0.119639 | 0.014198 | 0.035833 | -0.007187 | 0.074902 | -0.031750 | 0.071829 | 28.240 | No |
| rs2944271 | 7 | 57612133 | G/A | 0.100392 | 0.021293 | -0.102393 | 0.044517 | -0.071651 | 0.042363 | -0.019109 | 0.012514 | 0.006488 | 0.025159 | 0.032898 | 0.023563 | 22.229 | No |
| rs1429518 | 7 | 90992195 | T/A | -0.108336 | 0.021073 | 0.125087 | 0.044985 | 0.075270 | 0.041664 | 0.019912 | 0.012366 | -0.033083 | 0.025014 | 0.000120 | 0.022972 | 26.430 | No |
| rs2395022 | 7 | 98750379 | C/A | 0.224641 | 0.044266 | -0.137637 | 0.096466 | -0.274760 | 0.090036 | 0.014191 | 0.025951 | 0.017569 | 0.052887 | -0.036471 | 0.048958 | 25.754 | No |
| rs80153740 | 11 | 70798517 | G/C | -0.259603 | 0.051047 | 0.369010 | 0.104055 | 0.131712 | 0.097211 | -0.006346 | 0.030377 | -0.035892 | 0.059273 | 0.063276 | 0.054746 | 25.863 | No |
| rs28669908 | 15 | 78910267 | A/C | -0.110280 | 0.022686 | 0.021332 | 0.048757 | 0.034388 | 0.044233 | 0.003392 | 0.013152 | 0.008667 | 0.026682 | -0.000790 | 0.024601 | 23.631 | No |
| rs34901258 | 17 | 77696095 | T/C | -0.318227 | 0.062021 | 0.359269 | 0.127851 | 0.268561 | 0.116581 | 0.011583 | 0.035728 | 0.074605 | 0.071838 | -0.099867 | 0.067457 | 26.327 | No |
| rs117941804 | 20 | 13627319 | C/T | -0.203890 | 0.042428 | 0.225470 | 0.087451 | 0.185232 | 0.084820 | -0.035191 | 0.024904 | -0.024125 | 0.048514 | 0.081019 | 0.046348 | 23.093 | No |

**Table S124:** Cigarettes per day → Height (8 SNPs, 0 at the stricter selection threshold)

| | | | | Exposure | | | | | | Outcome | | | | | | | |
|---|---|---|---|---|---|---|---|---|---|---|---|---|---|---|---|---|---|
| SNP | Chr | Position (bp) | EA/OA | $\hat{\gamma}_o$ | SE | $\hat{\gamma}_f$ | SE | $\hat{\gamma}_m$ | SE | $\hat{\beta}_o$ | SE | $\hat{\beta}_f$ | SE | $\hat{\beta}_m$ | SE | $F$ | Strict |
| rs115931091 | 2 | 117993810 | T/C | -0.336581 | 0.063337 | 0.526638 | 0.134725 | 0.164670 | 0.119639 | -0.018595 | 0.028279 | -0.057161 | 0.057095 | 0.076465 | 0.054593 | 28.240 | No |
| rs2944271 | 7 | 57612133 | G/A | 0.100392 | 0.021293 | -0.102393 | 0.044517 | -0.071651 | 0.042363 | 0.008730 | 0.009863 | 0.015114 | 0.019480 | -0.024854 | 0.018358 | 22.229 | No |
| rs1429518 | 7 | 90992195 | T/A | -0.108336 | 0.021073 | 0.125087 | 0.044985 | 0.075270 | 0.041664 | -0.003044 | 0.009702 | -0.014101 | 0.019255 | 0.016742 | 0.017759 | 26.430 | No |
| rs2395022 | 7 | 98750379 | C/A | 0.224641 | 0.044266 | -0.137637 | 0.096466 | -0.274760 | 0.090036 | -0.012725 | 0.020479 | -0.094997 | 0.040844 | 0.094882 | 0.038044 | 25.754 | No |
| rs80153740 | 11 | 70798517 | G/C | -0.259603 | 0.051047 | 0.369010 | 0.104055 | 0.131712 | 0.097211 | 0.020275 | 0.023706 | -0.095987 | 0.046359 | 0.056348 | 0.043003 | 25.863 | No |
| rs28669908 | 15 | 78910267 | A/C | -0.110280 | 0.022686 | 0.021332 | 0.048757 | 0.034388 | 0.044233 | 0.013212 | 0.010330 | -0.010652 | 0.020629 | -0.011731 | 0.019068 | 23.631 | No |
| rs34901258 | 17 | 77696095 | T/C | -0.318227 | 0.062021 | 0.359269 | 0.127851 | 0.268561 | 0.116581 | -0.002864 | 0.028256 | 0.090367 | 0.055067 | -0.077186 | 0.050937 | 26.327 | No |
| rs117941804 | 20 | 13627319 | C/T | -0.203890 | 0.042428 | 0.225470 | 0.087451 | 0.185232 | 0.084820 | 0.004582 | 0.019741 | -0.011593 | 0.037560 | -0.012615 | 0.036018 | 23.093 | No |

**Table S125:** Cigarettes per day → Hourly income (8 SNPs, 0 at the stricter selection threshold)

| | | | | Exposure | | | | | | Outcome | | | | | | | |
|---|---|---|---|---|---|---|---|---|---|---|---|---|---|---|---|---|---|
| SNP | Chr | Position (bp) | EA/OA | $\hat{\gamma}_o$ | SE | $\hat{\gamma}_f$ | SE | $\hat{\gamma}_m$ | SE | $\hat{\beta}_o$ | SE | $\hat{\beta}_f$ | SE | $\hat{\beta}_m$ | SE | $F$ | Strict |
| rs115931091 | 2 | 117993810 | T/C | -0.336581 | 0.063337 | 0.526638 | 0.134725 | 0.164670 | 0.119639 | 0.044354 | 0.040506 | -0.026107 | 0.076453 | -0.016497 | 0.072051 | 28.240 | No |
| rs2944271 | 7 | 57612133 | G/A | 0.100392 | 0.021293 | -0.102393 | 0.044517 | -0.071651 | 0.042363 | 0.033445 | 0.014326 | -0.027060 | 0.026425 | -0.024911 | 0.024337 | 22.229 | No |
| rs1429518 | 7 | 90992195 | T/A | -0.108336 | 0.021073 | 0.125087 | 0.044985 | 0.075270 | 0.041664 | 0.008981 | 0.014154 | -0.003511 | 0.026177 | -0.006967 | 0.023605 | 26.430 | No |
| rs2395022 | 7 | 98750379 | C/A | 0.224641 | 0.044266 | -0.137637 | 0.096466 | -0.274760 | 0.090036 | -0.004181 | 0.029428 | 0.016004 | 0.054931 | 0.024397 | 0.050440 | 25.754 | No |
| rs80153740 | 11 | 70798517 | G/C | -0.259603 | 0.051047 | 0.369010 | 0.104055 | 0.131712 | 0.097211 | 0.006023 | 0.034606 | -0.011684 | 0.063091 | 0.001779 | 0.058327 | 25.863 | No |
| rs28669908 | 15 | 78910267 | A/C | -0.110280 | 0.022686 | 0.021332 | 0.048757 | 0.034388 | 0.044233 | 0.011618 | 0.015193 | 0.011570 | 0.028163 | -0.021346 | 0.025398 | 23.631 | No |
| rs34901258 | 17 | 77696095 | T/C | -0.318227 | 0.062021 | 0.359269 | 0.127851 | 0.268561 | 0.116581 | 0.009590 | 0.040667 | -0.048102 | 0.074283 | -0.007660 | 0.067645 | 26.327 | No |
| rs117941804 | 20 | 13627319 | C/T | -0.203890 | 0.042428 | 0.225470 | 0.087451 | 0.185232 | 0.084820 | 0.028993 | 0.028380 | -0.069129 | 0.051181 | -0.003745 | 0.048079 | 23.093 | No |

**Table S126:** Cigarettes per day → Household income (8 SNPs, 0 at the stricter selection threshold)

| | | | | Exposure | | | | | | Outcome | | | | | | | |
|---|---|---|---|---|---|---|---|---|---|---|---|---|---|---|---|---|---|
| SNP | Chr | Position (bp) | EA/OA | $\hat{\gamma}_o$ | SE | $\hat{\gamma}_f$ | SE | $\hat{\gamma}_m$ | SE | $\hat{\beta}_o$ | SE | $\hat{\beta}_f$ | SE | $\hat{\beta}_m$ | SE | $F$ | Strict |
| rs115931091 | 2 | 117993810 | T/C | -0.336581 | 0.063337 | 0.526638 | 0.134725 | 0.164670 | 0.119639 | 0.022187 | 0.033050 | 0.018525 | 0.067783 | -0.045755 | 0.064355 | 28.240 | No |
| rs2944271 | 7 | 57612133 | G/A | 0.100392 | 0.021293 | -0.102393 | 0.044517 | -0.071651 | 0.042363 | 0.008936 | 0.011686 | 0.022672 | 0.022973 | -0.026260 | 0.021433 | 22.229 | No |
| rs1429518 | 7 | 90992195 | T/A | -0.108336 | 0.021073 | 0.125087 | 0.044985 | 0.075270 | 0.041664 | 0.000450 | 0.011542 | 0.012346 | 0.022817 | -0.007350 | 0.020851 | 26.430 | No |
| rs2395022 | 7 | 98750379 | C/A | 0.224641 | 0.044266 | -0.137637 | 0.096466 | -0.274760 | 0.090036 | -0.013077 | 0.024098 | -0.040993 | 0.048481 | 0.104035 | 0.044731 | 25.754 | No |
| rs80153740 | 11 | 70798517 | G/C | -0.259603 | 0.051047 | 0.369010 | 0.104055 | 0.131712 | 0.097211 | -0.048322 | 0.028091 | 0.110153 | 0.054378 | -0.020699 | 0.050416 | 25.863 | No |
| rs28669908 | 15 | 78910267 | A/C | -0.110280 | 0.022686 | 0.021332 | 0.048757 | 0.034388 | 0.044233 | 0.018924 | 0.012307 | -0.021230 | 0.024456 | 0.005815 | 0.022400 | 23.631 | No |
| rs34901258 | 17 | 77696095 | T/C | -0.318227 | 0.062021 | 0.359269 | 0.127851 | 0.268561 | 0.116581 | 0.040114 | 0.033459 | 0.002202 | 0.065129 | -0.091106 | 0.059938 | 26.327 | No |
| rs117941804 | 20 | 13627319 | C/T | -0.203890 | 0.042428 | 0.225470 | 0.087451 | 0.185232 | 0.084820 | -0.009051 | 0.023395 | 0.018174 | 0.044373 | -0.009743 | 0.042206 | 23.093 | No |

**Table S127:** Cigarettes per day → Migraine (8 SNPs, 0 at the stricter selection threshold)

| | | | | Exposure | | | | | | Outcome | | | | | | | |
|---|---|---|---|---|---|---|---|---|---|---|---|---|---|---|---|---|---|
| SNP | Chr | Position (bp) | EA/OA | $\hat{\gamma}_o$ | SE | $\hat{\gamma}_f$ | SE | $\hat{\gamma}_m$ | SE | $\hat{\beta}_o$ | SE | $\hat{\beta}_f$ | SE | $\hat{\beta}_m$ | SE | $F$ | Strict |
| rs115931091 | 2 | 117993810 | T/C | -0.336581 | 0.063337 | 0.526638 | 0.134725 | 0.164670 | 0.119639 | -0.018745 | 0.010823 | 0.035040 | 0.022438 | 0.005112 | 0.021346 | 28.240 | No |
| rs2944271 | 7 | 57612133 | G/A | 0.100392 | 0.021293 | -0.102393 | 0.044517 | -0.071651 | 0.042363 | -0.004822 | 0.003802 | 0.000385 | 0.007615 | 0.010334 | 0.007118 | 22.229 | No |
| rs1429518 | 7 | 90992195 | T/A | -0.108336 | 0.021073 | 0.125087 | 0.044985 | 0.075270 | 0.041664 | 0.001388 | 0.003791 | 0.007664 | 0.007600 | -0.012416 | 0.006949 | 26.430 | No |
| rs2395022 | 7 | 98750379 | C/A | 0.224641 | 0.044266 | -0.137637 | 0.096466 | -0.274760 | 0.090036 | -0.000372 | 0.007862 | 0.011336 | 0.015889 | -0.013793 | 0.014749 | 25.754 | No |
| rs80153740 | 11 | 70798517 | G/C | -0.259603 | 0.051047 | 0.369010 | 0.104055 | 0.131712 | 0.097211 | 0.000090 | 0.009100 | 0.021211 | 0.018027 | -0.023474 | 0.016703 | 25.863 | No |
| rs28669908 | 15 | 78910267 | A/C | -0.110280 | 0.022686 | 0.021332 | 0.048757 | 0.034388 | 0.044233 | 0.004699 | 0.004031 | -0.015693 | 0.008110 | 0.004050 | 0.007448 | 23.631 | No |
| rs34901258 | 17 | 77696095 | T/C | -0.318227 | 0.062021 | 0.359269 | 0.127851 | 0.268561 | 0.116581 | 0.009710 | 0.010871 | -0.003847 | 0.021500 | -0.015569 | 0.019790 | 26.327 | No |
| rs117941804 | 20 | 13627319 | C/T | -0.203890 | 0.042428 | 0.225470 | 0.087451 | 0.185232 | 0.084820 | -0.010897 | 0.007563 | -0.000005 | 0.014659 | 0.026289 | 0.013901 | 23.093 | No |

**Table S128:** Cigarettes per day → Morningness (8 SNPs, 0 at the stricter selection threshold)

| | | | | Exposure | | | | | | Outcome | | | | | | | |
|---|---|---|---|---|---|---|---|---|---|---|---|---|---|---|---|---|---|
| SNP | Chr | Position (bp) | EA/OA | $\hat{\gamma}_o$ | SE | $\hat{\gamma}_f$ | SE | $\hat{\gamma}_m$ | SE | $\hat{\beta}_o$ | SE | $\hat{\beta}_f$ | SE | $\hat{\beta}_m$ | SE | $F$ | Strict |
| rs115931091 | 2 | 117993810 | T/C | -0.336581 | 0.063337 | 0.526638 | 0.134725 | 0.164670 | 0.119639 | 0.013188 | 0.034256 | 0.071303 | 0.070870 | -0.062883 | 0.067511 | 28.240 | No |
| rs2944271 | 7 | 57612133 | G/A | 0.100392 | 0.021293 | -0.102393 | 0.044517 | -0.071651 | 0.042363 | 0.002367 | 0.011949 | 0.015419 | 0.023969 | -0.014261 | 0.022418 | 22.229 | No |
| rs1429518 | 7 | 90992195 | T/A | -0.108336 | 0.021073 | 0.125087 | 0.044985 | 0.075270 | 0.041664 | -0.000961 | 0.011897 | 0.019622 | 0.023858 | -0.014912 | 0.021814 | 26.430 | No |
| rs2395022 | 7 | 98750379 | C/A | 0.224641 | 0.044266 | -0.137637 | 0.096466 | -0.274760 | 0.090036 | -0.011516 | 0.024773 | 0.032237 | 0.050076 | -0.015708 | 0.046525 | 25.754 | No |
| rs80153740 | 11 | 70798517 | G/C | -0.259603 | 0.051047 | 0.369010 | 0.104055 | 0.131712 | 0.097211 | -0.024717 | 0.028657 | 0.026256 | 0.056792 | 0.022826 | 0.052674 | 25.863 | No |
| rs28669908 | 15 | 78910267 | A/C | -0.110280 | 0.022686 | 0.021332 | 0.048757 | 0.034388 | 0.044233 | 0.018201 | 0.012679 | -0.026140 | 0.025586 | -0.003338 | 0.023475 | 23.631 | No |
| rs34901258 | 17 | 77696095 | T/C | -0.318227 | 0.062021 | 0.359269 | 0.127851 | 0.268561 | 0.116581 | -0.006149 | 0.034249 | -0.069532 | 0.067857 | 0.116592 | 0.062634 | 26.327 | No |
| rs117941804 | 20 | 13627319 | C/T | -0.203890 | 0.042428 | 0.225470 | 0.087451 | 0.185232 | 0.084820 | 0.002822 | 0.023873 | -0.002791 | 0.046312 | -0.013894 | 0.044081 | 23.093 | No |

**Table S129:** Cigarettes per day → Myopia (8 SNPs, 0 at the stricter selection threshold)

| | | | | Exposure | | | | | | Outcome | | | | | | | |
|---|---|---|---|---|---|---|---|---|---|---|---|---|---|---|---|---|---|
| SNP | Chr | Position (bp) | EA/OA | $\hat{\gamma}_o$ | SE | $\hat{\gamma}_f$ | SE | $\hat{\gamma}_m$ | SE | $\hat{\beta}_o$ | SE | $\hat{\beta}_f$ | SE | $\hat{\beta}_m$ | SE | $F$ | Strict |
| rs115931091 | 2 | 117993810 | T/C | -0.336581 | 0.063337 | 0.526638 | 0.134725 | 0.164670 | 0.119639 | 0.011685 | 0.025236 | 0.053591 | 0.046109 | -0.072498 | 0.043380 | 28.240 | No |
| rs2944271 | 7 | 57612133 | G/A | 0.100392 | 0.021293 | -0.102393 | 0.044517 | -0.071651 | 0.042363 | 0.010798 | 0.008941 | -0.004861 | 0.015790 | -0.022700 | 0.014671 | 22.229 | No |
| rs1429518 | 7 | 90992195 | T/A | -0.108336 | 0.021073 | 0.125087 | 0.044985 | 0.075270 | 0.041664 | -0.000630 | 0.008799 | -0.013227 | 0.015607 | 0.018130 | 0.013969 | 26.430 | No |
| rs2395022 | 7 | 98750379 | C/A | 0.224641 | 0.044266 | -0.137637 | 0.096466 | -0.274760 | 0.090036 | -0.019053 | 0.018241 | 0.012653 | 0.033090 | 0.014185 | 0.029720 | 25.754 | No |
| rs80153740 | 11 | 70798517 | G/C | -0.259603 | 0.051047 | 0.369010 | 0.104055 | 0.131712 | 0.097211 | 0.012887 | 0.020854 | -0.020304 | 0.036389 | 0.001305 | 0.033131 | 25.863 | No |
| rs28669908 | 15 | 78910267 | A/C | -0.110280 | 0.022686 | 0.021332 | 0.048757 | 0.034388 | 0.044233 | -0.004760 | 0.009467 | -0.002723 | 0.016972 | 0.013646 | 0.015227 | 23.631 | No |
| rs34901258 | 17 | 77696095 | T/C | -0.318227 | 0.062021 | 0.359269 | 0.127851 | 0.268561 | 0.116581 | -0.019765 | 0.025963 | -0.016009 | 0.043787 | 0.036851 | 0.040403 | 26.327 | No |
| rs117941804 | 20 | 13627319 | C/T | -0.203890 | 0.042428 | 0.225470 | 0.087451 | 0.185232 | 0.084820 | 0.007570 | 0.017381 | 0.006787 | 0.029739 | -0.019185 | 0.028550 | 23.093 | No |

**Table S130:** Cigarettes per day → Neuroticism (8 SNPs, 0 at the stricter selection threshold)

| | | | | Exposure | | | | | | Outcome | | | | | | | |
|---|---|---|---|---|---|---|---|---|---|---|---|---|---|---|---|---|---|
| SNP | Chr | Position (bp) | EA/OA | $\hat{\gamma}_o$ | SE | $\hat{\gamma}_f$ | SE | $\hat{\gamma}_m$ | SE | $\hat{\beta}_o$ | SE | $\hat{\beta}_f$ | SE | $\hat{\beta}_m$ | SE | $F$ | Strict |
| rs115931091 | 2 | 117993810 | T/C | -0.336581 | 0.063337 | 0.526638 | 0.134725 | 0.164670 | 0.119639 | -0.014255 | 0.037622 | -0.086661 | 0.076603 | 0.107207 | 0.072902 | 28.240 | No |
| rs2944271 | 7 | 57612133 | G/A | 0.100392 | 0.021293 | -0.102393 | 0.044517 | -0.071651 | 0.042363 | -0.014062 | 0.013166 | -0.001563 | 0.026104 | 0.020187 | 0.024357 | 22.229 | No |
| rs1429518 | 7 | 90992195 | T/A | -0.108336 | 0.021073 | 0.125087 | 0.044985 | 0.075270 | 0.041664 | 0.004856 | 0.013143 | -0.018215 | 0.026143 | 0.011212 | 0.023860 | 26.430 | No |
| rs2395022 | 7 | 98750379 | C/A | 0.224641 | 0.044266 | -0.137637 | 0.096466 | -0.274760 | 0.090036 | 0.005276 | 0.027320 | -0.003021 | 0.055289 | -0.022695 | 0.050867 | 25.754 | No |
| rs80153740 | 11 | 70798517 | G/C | -0.259603 | 0.051047 | 0.369010 | 0.104055 | 0.131712 | 0.097211 | 0.041476 | 0.031873 | -0.056271 | 0.062423 | -0.028789 | 0.057602 | 25.863 | No |
| rs28669908 | 15 | 78910267 | A/C | -0.110280 | 0.022686 | 0.021332 | 0.048757 | 0.034388 | 0.044233 | -0.002413 | 0.014000 | 0.030726 | 0.028027 | -0.027174 | 0.025627 | 23.631 | No |
| rs34901258 | 17 | 77696095 | T/C | -0.318227 | 0.062021 | 0.359269 | 0.127851 | 0.268561 | 0.116581 | -0.013612 | 0.037650 | 0.001172 | 0.074953 | 0.028820 | 0.068952 | 26.327 | No |
| rs117941804 | 20 | 13627319 | C/T | -0.203890 | 0.042428 | 0.225470 | 0.087451 | 0.185232 | 0.084820 | 0.029087 | 0.026500 | 0.021183 | 0.051169 | -0.083765 | 0.048301 | 23.093 | No |

**Table S131:** Cigarettes per day → Non-HDL cholesterol (8 SNPs, 0 at the stricter selection threshold)

| | | | | Exposure | | | | | | Outcome | | | | | | | |
|---|---|---|---|---|---|---|---|---|---|---|---|---|---|---|---|---|---|
| SNP | Chr | Position (bp) | EA/OA | $\hat{\gamma}_o$ | SE | $\hat{\gamma}_f$ | SE | $\hat{\gamma}_m$ | SE | $\hat{\beta}_o$ | SE | $\hat{\beta}_f$ | SE | $\hat{\beta}_m$ | SE | $F$ | Strict |
| rs115931091 | 2 | 117993810 | T/C | -0.336581 | 0.063337 | 0.526638 | 0.134725 | 0.164670 | 0.119639 | 0.009298 | 0.034592 | 0.074567 | 0.071928 | -0.105428 | 0.068756 | 28.240 | No |
| rs2944271 | 7 | 57612133 | G/A | 0.100392 | 0.021293 | -0.102393 | 0.044517 | -0.071651 | 0.042363 | -0.001699 | 0.012091 | 0.040107 | 0.024366 | -0.044745 | 0.022843 | 22.229 | No |
| rs1429518 | 7 | 90992195 | T/A | -0.108336 | 0.021073 | 0.125087 | 0.044985 | 0.075270 | 0.041664 | 0.003891 | 0.011997 | 0.023563 | 0.024159 | -0.031951 | 0.022152 | 26.430 | No |
| rs2395022 | 7 | 98750379 | C/A | 0.224641 | 0.044266 | -0.137637 | 0.096466 | -0.274760 | 0.090036 | -0.007075 | 0.025110 | 0.024758 | 0.050865 | -0.012238 | 0.047116 | 25.754 | No |
| rs80153740 | 11 | 70798517 | G/C | -0.259603 | 0.051047 | 0.369010 | 0.104055 | 0.131712 | 0.097211 | -0.015223 | 0.029096 | 0.038955 | 0.057685 | 0.016074 | 0.053317 | 25.863 | No |
| rs28669908 | 15 | 78910267 | A/C | -0.110280 | 0.022686 | 0.021332 | 0.048757 | 0.034388 | 0.044233 | 0.008040 | 0.012768 | -0.034567 | 0.025830 | 0.013371 | 0.023737 | 23.631 | No |
| rs34901258 | 17 | 77696095 | T/C | -0.318227 | 0.062021 | 0.359269 | 0.127851 | 0.268561 | 0.116581 | -0.064192 | 0.034665 | -0.076924 | 0.069143 | 0.184558 | 0.064107 | 26.327 | No |
| rs117941804 | 20 | 13627319 | C/T | -0.203890 | 0.042428 | 0.225470 | 0.087451 | 0.185232 | 0.084820 | -0.000264 | 0.024249 | -0.058034 | 0.047190 | 0.049331 | 0.044916 | 23.093 | No |

**Table S132:** Cigarettes per day → Number of children (8 SNPs, 0 at the stricter selection threshold)

| | | | | Exposure | | | | | | Outcome | | | | | | | |
|---|---|---|---|---|---|---|---|---|---|---|---|---|---|---|---|---|---|
| SNP | Chr | Position (bp) | EA/OA | $\hat{\gamma}_o$ | SE | $\hat{\gamma}_f$ | SE | $\hat{\gamma}_m$ | SE | $\hat{\beta}_o$ | SE | $\hat{\beta}_f$ | SE | $\hat{\beta}_m$ | SE | $F$ | Strict |
| rs115931091 | 2 | 117993810 | T/C | -0.336581 | 0.063337 | 0.526638 | 0.134725 | 0.164670 | 0.119639 | 0.025044 | 0.033849 | 0.035748 | 0.070171 | -0.079191 | 0.066846 | 28.240 | No |
| rs2944271 | 7 | 57612133 | G/A | 0.100392 | 0.021293 | -0.102393 | 0.044517 | -0.071651 | 0.042363 | 0.001768 | 0.011834 | -0.000905 | 0.023759 | -0.004786 | 0.022217 | 22.229 | No |
| rs1429518 | 7 | 90992195 | T/A | -0.108336 | 0.021073 | 0.125087 | 0.044985 | 0.075270 | 0.041664 | -0.002359 | 0.011778 | 0.014215 | 0.023649 | -0.014458 | 0.021615 | 26.430 | No |
| rs2395022 | 7 | 98750379 | C/A | 0.224641 | 0.044266 | -0.137637 | 0.096466 | -0.274760 | 0.090036 | -0.002125 | 0.024527 | -0.013297 | 0.049602 | 0.014559 | 0.046083 | 25.754 | No |
| rs80153740 | 11 | 70798517 | G/C | -0.259603 | 0.051047 | 0.369010 | 0.104055 | 0.131712 | 0.097211 | -0.023233 | 0.028393 | 0.098001 | 0.056290 | -0.046899 | 0.052260 | 25.863 | No |
| rs28669908 | 15 | 78910267 | A/C | -0.110280 | 0.022686 | 0.021332 | 0.048757 | 0.034388 | 0.044233 | 0.005769 | 0.012544 | -0.026950 | 0.025343 | 0.024596 | 0.023257 | 23.631 | No |
| rs34901258 | 17 | 77696095 | T/C | -0.318227 | 0.062021 | 0.359269 | 0.127851 | 0.268561 | 0.116581 | 0.027008 | 0.033953 | -0.058928 | 0.067247 | 0.007334 | 0.062057 | 26.327 | No |
| rs117941804 | 20 | 13627319 | C/T | -0.203890 | 0.042428 | 0.225470 | 0.087451 | 0.185232 | 0.084820 | 0.039321 | 0.023656 | 0.005955 | 0.045964 | -0.060573 | 0.043712 | 23.093 | No |

**Table S133:** Cigarettes per day → Self-rated health (8 SNPs, 0 at the stricter selection threshold)

| | | | | Exposure | | | | | | Outcome | | | | | | | |
|---|---|---|---|---|---|---|---|---|---|---|---|---|---|---|---|---|---|
| SNP | Chr | Position (bp) | EA/OA | $\hat{\gamma}_o$ | SE | $\hat{\gamma}_f$ | SE | $\hat{\gamma}_m$ | SE | $\hat{\beta}_o$ | SE | $\hat{\beta}_f$ | SE | $\hat{\beta}_m$ | SE | $F$ | Strict |
| rs115931091 | 2 | 117993810 | T/C | -0.336581 | 0.063337 | 0.526638 | 0.134725 | 0.164670 | 0.119639 | 0.004507 | 0.034043 | -0.003970 | 0.070380 | -0.004005 | 0.067024 | 28.240 | No |
| rs2944271 | 7 | 57612133 | G/A | 0.100392 | 0.021293 | -0.102393 | 0.044517 | -0.071651 | 0.042363 | 0.004204 | 0.011889 | 0.022458 | 0.023835 | -0.030905 | 0.022303 | 22.229 | No |
| rs1429518 | 7 | 90992195 | T/A | -0.108336 | 0.021073 | 0.125087 | 0.044985 | 0.075270 | 0.041664 | 0.010441 | 0.011826 | -0.005162 | 0.023710 | -0.014673 | 0.021686 | 26.430 | No |
| rs2395022 | 7 | 98750379 | C/A | 0.224641 | 0.044266 | -0.137637 | 0.096466 | -0.274760 | 0.090036 | -0.027193 | 0.024664 | 0.019132 | 0.049774 | 0.042082 | 0.046275 | 25.754 | No |
| rs80153740 | 11 | 70798517 | G/C | -0.259603 | 0.051047 | 0.369010 | 0.104055 | 0.131712 | 0.097211 | -0.002965 | 0.028528 | 0.030274 | 0.056496 | -0.026412 | 0.052385 | 25.863 | No |
| rs28669908 | 15 | 78910267 | A/C | -0.110280 | 0.022686 | 0.021332 | 0.048757 | 0.034388 | 0.044233 | 0.017472 | 0.012597 | -0.003209 | 0.025440 | -0.017218 | 0.023366 | 23.631 | No |
| rs34901258 | 17 | 77696095 | T/C | -0.318227 | 0.062021 | 0.359269 | 0.127851 | 0.268561 | 0.116581 | -0.021443 | 0.034085 | -0.001270 | 0.067492 | 0.025067 | 0.062285 | 26.327 | No |
| rs117941804 | 20 | 13627319 | C/T | -0.203890 | 0.042428 | 0.225470 | 0.087451 | 0.185232 | 0.084820 | -0.021819 | 0.023783 | 0.016382 | 0.046043 | 0.036941 | 0.043856 | 23.093 | No |

**Table S134:** Cigarettes per day → Subjective well-being (8 SNPs, 0 at the stricter selection threshold)

| | | | | Exposure | | | | | | Outcome | | | | | | | |
|---|---|---|---|---|---|---|---|---|---|---|---|---|---|---|---|---|---|
| SNP | Chr | Position (bp) | EA/OA | $\hat{\gamma}_o$ | SE | $\hat{\gamma}_f$ | SE | $\hat{\gamma}_m$ | SE | $\hat{\beta}_o$ | SE | $\hat{\beta}_f$ | SE | $\hat{\beta}_m$ | SE | $F$ | Strict |
| rs115931091 | 2 | 117993810 | T/C | -0.336581 | 0.063337 | 0.526638 | 0.134725 | 0.164670 | 0.119639 | -0.022945 | 0.054713 | 0.063158 | 0.113651 | -0.003696 | 0.103365 | 28.240 | No |
| rs2944271 | 7 | 57612133 | G/A | 0.100392 | 0.021293 | -0.102393 | 0.044517 | -0.071651 | 0.042363 | 0.013801 | 0.019305 | -0.034292 | 0.038253 | 0.008457 | 0.036396 | 22.229 | No |
| rs1429518 | 7 | 90992195 | T/A | -0.108336 | 0.021073 | 0.125087 | 0.044985 | 0.075270 | 0.041664 | 0.015398 | 0.019104 | 0.026944 | 0.036998 | -0.053396 | 0.034131 | 26.430 | No |
| rs2395022 | 7 | 98750379 | C/A | 0.224641 | 0.044266 | -0.137637 | 0.096466 | -0.274760 | 0.090036 | 0.008387 | 0.039737 | -0.096468 | 0.082703 | 0.034823 | 0.077795 | 25.754 | No |
| rs80153740 | 11 | 70798517 | G/C | -0.259603 | 0.051047 | 0.369010 | 0.104055 | 0.131712 | 0.097211 | -0.041462 | 0.045154 | 0.057790 | 0.089201 | 0.006049 | 0.084209 | 25.863 | No |
| rs28669908 | 15 | 78910267 | A/C | -0.110280 | 0.022686 | 0.021332 | 0.048757 | 0.034388 | 0.044233 | -0.006524 | 0.020176 | 0.027816 | 0.039943 | -0.016733 | 0.037018 | 23.631 | No |
| rs34901258 | 17 | 77696095 | T/C | -0.318227 | 0.062021 | 0.359269 | 0.127851 | 0.268561 | 0.116581 | -0.030694 | 0.057302 | 0.142887 | 0.112691 | -0.043866 | 0.096801 | 26.327 | No |
| rs117941804 | 20 | 13627319 | C/T | -0.203890 | 0.042428 | 0.225470 | 0.087451 | 0.185232 | 0.084820 | 0.023317 | 0.037886 | -0.138249 | 0.070349 | 0.083104 | 0.069893 | 23.093 | No |

**Table S135:** Cigarettes per day → Systolic blood pressure (8 SNPs, 0 at the stricter selection threshold)

| | | | | Exposure | | | | | | Outcome | | | | | | | |
|---|---|---|---|---|---|---|---|---|---|---|---|---|---|---|---|---|---|
| SNP | Chr | Position (bp) | EA/OA | $\hat{\gamma}_o$ | SE | $\hat{\gamma}_f$ | SE | $\hat{\gamma}_m$ | SE | $\hat{\beta}_o$ | SE | $\hat{\beta}_f$ | SE | $\hat{\beta}_m$ | SE | $F$ | Strict |
| rs115931091 | 2 | 117993810 | T/C | -0.336581 | 0.063337 | 0.526638 | 0.134725 | 0.164670 | 0.119639 | 0.022940 | 0.034063 | -0.064414 | 0.070579 | 0.027312 | 0.067159 | 28.240 | No |
| rs2944271 | 7 | 57612133 | G/A | 0.100392 | 0.021293 | -0.102393 | 0.044517 | -0.071651 | 0.042363 | -0.005930 | 0.011877 | 0.034159 | 0.023967 | -0.023342 | 0.022446 | 22.229 | No |
| rs1429518 | 7 | 90992195 | T/A | -0.108336 | 0.021073 | 0.125087 | 0.044985 | 0.075270 | 0.041664 | 0.003147 | 0.011800 | 0.010261 | 0.023860 | -0.021303 | 0.021856 | 26.430 | No |
| rs2395022 | 7 | 98750379 | C/A | 0.224641 | 0.044266 | -0.137637 | 0.096466 | -0.274760 | 0.090036 | 0.037017 | 0.024609 | 0.023910 | 0.050060 | -0.081056 | 0.046537 | 25.754 | No |
| rs80153740 | 11 | 70798517 | G/C | -0.259603 | 0.051047 | 0.369010 | 0.104055 | 0.131712 | 0.097211 | -0.015984 | 0.028535 | 0.030636 | 0.056796 | 0.011446 | 0.052648 | 25.863 | No |
| rs28669908 | 15 | 78910267 | A/C | -0.110280 | 0.022686 | 0.021332 | 0.048757 | 0.034388 | 0.044233 | 0.018382 | 0.012562 | -0.025099 | 0.025531 | -0.009996 | 0.023478 | 23.631 | No |
| rs34901258 | 17 | 77696095 | T/C | -0.318227 | 0.062021 | 0.359269 | 0.127851 | 0.268561 | 0.116581 | 0.026054 | 0.034033 | -0.057187 | 0.067616 | 0.021994 | 0.062503 | 26.327 | No |
| rs117941804 | 20 | 13627319 | C/T | -0.203890 | 0.042428 | 0.225470 | 0.087451 | 0.185232 | 0.084820 | 0.009381 | 0.023695 | 0.029043 | 0.046322 | -0.046034 | 0.044070 | 23.093 | No |

### Cognitive performance

**Table S136:** Cognitive performance → Age at first birth (10 SNPs, 1 at the stricter selection threshold)

| | | | | Exposure | | | | | | Outcome | | | | | | | |
|---|---|---|---|---|---|---|---|---|---|---|---|---|---|---|---|---|---|
| SNP | Chr | Position (bp) | EA/OA | $\hat{\gamma}_o$ | SE | $\hat{\gamma}_f$ | SE | $\hat{\gamma}_m$ | SE | $\hat{\beta}_o$ | SE | $\hat{\beta}_f$ | SE | $\hat{\beta}_m$ | SE | $F$ | Strict |
| rs13432716 | 2 | 42167674 | C/T | -0.122979 | 0.026915 | 0.162526 | 0.052268 | 0.064386 | 0.048598 | 0.033303 | 0.026706 | 0.006077 | 0.055269 | -0.082380 | 0.051416 | 20.877 | No |
| rs10211399 | 2 | 105970891 | T/G | -0.112528 | 0.023826 | 0.163807 | 0.046258 | 0.054630 | 0.044379 | 0.016604 | 0.023540 | 0.045150 | 0.049019 | -0.058554 | 0.046256 | 22.306 | No |
| rs1975554 | 2 | 223540299 | C/T | 0.094808 | 0.020633 | -0.072727 | 0.040609 | -0.098797 | 0.037652 | -0.007085 | 0.020297 | -0.047770 | 0.042407 | 0.067255 | 0.038540 | 21.114 | No |
| rs4676797 | 3 | 120261365 | A/T | 0.361144 | 0.073837 | -0.493583 | 0.147820 | -0.217633 | 0.141824 | 0.072788 | 0.067757 | -0.016104 | 0.148772 | -0.155523 | 0.137257 | 23.923 | No |
| rs11733751 | 4 | 11638235 | T/G | 0.079931 | 0.016853 | -0.117963 | 0.033518 | -0.029178 | 0.030769 | 0.022816 | 0.016755 | -0.027847 | 0.035170 | -0.025032 | 0.032196 | 22.494 | No |
| rs6891113 | 5 | 81393118 | G/A | 0.077170 | 0.016511 | -0.047109 | 0.032328 | -0.091698 | 0.029681 | 0.017448 | 0.016269 | -0.032297 | 0.033363 | 0.014673 | 0.029983 | 21.845 | No |
| rs319589 | 5 | 134255333 | A/G | -0.072554 | 0.015604 | 0.058382 | 0.031063 | 0.093508 | 0.029639 | 0.003866 | 0.015481 | -0.008357 | 0.032518 | -0.002904 | 0.030299 | 21.620 | No |
| rs55848061 | 7 | 3454639 | A/T | 0.095239 | 0.016353 | -0.115224 | 0.031723 | -0.039593 | 0.029507 | 0.024715 | 0.016236 | -0.017787 | 0.033537 | -0.013252 | 0.030612 | 33.918 | Yes |
| rs72703427 | 9 | 21494476 | T/C | -0.168677 | 0.035815 | 0.202594 | 0.072124 | 0.134101 | 0.068088 | -0.130105 | 0.035856 | 0.236716 | 0.077626 | 0.004799 | 0.074096 | 22.181 | No |
| rs75056252 | 18 | 65712339 | G/A | 0.216029 | 0.046772 | -0.269735 | 0.094080 | -0.168027 | 0.086904 | 0.072748 | 0.047264 | -0.032234 | 0.094683 | -0.131009 | 0.087422 | 21.333 | No |

**Table S137:** Cognitive performance → Age at menarche (10 SNPs, 1 at the stricter selection threshold)

| | | | | Exposure | | | | | | Outcome | | | | | | | |
|---|---|---|---|---|---|---|---|---|---|---|---|---|---|---|---|---|---|
| SNP | Chr | Position (bp) | EA/OA | $\hat{\gamma}_o$ | SE | $\hat{\gamma}_f$ | SE | $\hat{\gamma}_m$ | SE | $\hat{\beta}_o$ | SE | $\hat{\beta}_f$ | SE | $\hat{\beta}_m$ | SE | $F$ | Strict |
| rs13432716 | 2 | 42167674 | C/T | -0.122979 | 0.026915 | 0.162526 | 0.052268 | 0.064386 | 0.048598 | -0.005997 | 0.023147 | 0.011223 | 0.045047 | 0.007950 | 0.041431 | 20.877 | No |
| rs10211399 | 2 | 105970891 | T/G | -0.112528 | 0.023826 | 0.163807 | 0.046258 | 0.054630 | 0.044379 | 0.000250 | 0.020262 | -0.002216 | 0.039811 | 0.007890 | 0.037428 | 22.306 | No |
| rs1975554 | 2 | 223540299 | C/T | 0.094808 | 0.020633 | -0.072727 | 0.040609 | -0.098797 | 0.037652 | 0.035525 | 0.017350 | -0.027061 | 0.035045 | -0.049380 | 0.031498 | 21.114 | No |
| rs4676797 | 3 | 120261365 | A/T | 0.361144 | 0.073837 | -0.493583 | 0.147820 | -0.217633 | 0.141824 | -0.102530 | 0.059120 | 0.152233 | 0.120773 | 0.004860 | 0.108498 | 23.923 | No |
| rs11733751 | 4 | 11638235 | T/G | 0.079931 | 0.016853 | -0.117963 | 0.033518 | -0.029178 | 0.030769 | 0.004226 | 0.014372 | -0.017934 | 0.028790 | 0.003639 | 0.026134 | 22.494 | No |
| rs6891113 | 5 | 81393118 | G/A | 0.077170 | 0.016511 | -0.047109 | 0.032328 | -0.091698 | 0.029681 | -0.019405 | 0.014003 | 0.019120 | 0.027701 | 0.004518 | 0.024857 | 21.845 | No |
| rs319589 | 5 | 134255333 | A/G | -0.072554 | 0.015604 | 0.058382 | 0.031063 | 0.093508 | 0.029639 | 0.032187 | 0.013264 | -0.043657 | 0.026533 | -0.009320 | 0.024517 | 21.620 | No |
| rs55848061 | 7 | 3454639 | A/T | 0.095239 | 0.016353 | -0.115224 | 0.031723 | -0.039593 | 0.029507 | -0.018162 | 0.013875 | -0.002455 | 0.027608 | 0.033470 | 0.025093 | 33.918 | Yes |
| rs72703427 | 9 | 21494476 | T/C | -0.168677 | 0.035815 | 0.202594 | 0.072124 | 0.134101 | 0.068088 | 0.043655 | 0.030586 | -0.071090 | 0.062611 | -0.017983 | 0.059051 | 22.181 | No |
| rs75056252 | 18 | 65712339 | G/A | 0.216029 | 0.046772 | -0.269735 | 0.094080 | -0.168027 | 0.086904 | 0.113600 | 0.040411 | -0.135566 | 0.079298 | -0.122445 | 0.074283 | 21.333 | No |

**Table S138:** Cognitive performance → Asthma (10 SNPs, 1 at the stricter selection threshold)

| | | | | Exposure | | | | | | Outcome | | | | | | | |
|---|---|---|---|---|---|---|---|---|---|---|---|---|---|---|---|---|---|
| SNP | Chr | Position (bp) | EA/OA | $\hat{\gamma}_o$ | SE | $\hat{\gamma}_f$ | SE | $\hat{\gamma}_m$ | SE | $\hat{\beta}_o$ | SE | $\hat{\beta}_f$ | SE | $\hat{\beta}_m$ | SE | $F$ | Strict |
| rs13432716 | 2 | 42167674 | C/T | -0.122979 | 0.026915 | 0.162526 | 0.052268 | 0.064386 | 0.048598 | 0.004244 | 0.006487 | -0.005847 | 0.012826 | -0.000623 | 0.011919 | 20.877 | No |
| rs10211399 | 2 | 105970891 | T/G | -0.112528 | 0.023826 | 0.163807 | 0.046258 | 0.054630 | 0.044379 | 0.004326 | 0.005697 | -0.011226 | 0.011479 | 0.001674 | 0.010794 | 22.306 | No |
| rs1975554 | 2 | 223540299 | C/T | 0.094808 | 0.020633 | -0.072727 | 0.040609 | -0.098797 | 0.037652 | -0.006066 | 0.004875 | 0.003091 | 0.009770 | 0.009753 | 0.008929 | 21.114 | No |
| rs4676797 | 3 | 120261365 | A/T | 0.361144 | 0.073837 | -0.493583 | 0.147820 | -0.217633 | 0.141824 | 0.001048 | 0.016959 | 0.009476 | 0.034684 | -0.006048 | 0.033083 | 23.923 | No |
| rs11733751 | 4 | 11638235 | T/G | 0.079931 | 0.016853 | -0.117963 | 0.033518 | -0.029178 | 0.030769 | -0.000893 | 0.004064 | 0.004220 | 0.008101 | -0.000636 | 0.007359 | 22.494 | No |
| rs6891113 | 5 | 81393118 | G/A | 0.077170 | 0.016511 | -0.047109 | 0.032328 | -0.091698 | 0.029681 | 0.001035 | 0.003926 | 0.002095 | 0.007853 | -0.004261 | 0.007122 | 21.845 | No |
| rs319589 | 5 | 134255333 | A/G | -0.072554 | 0.015604 | 0.058382 | 0.031063 | 0.093508 | 0.029639 | -0.002406 | 0.003724 | -0.000004 | 0.007531 | 0.004176 | 0.007029 | 21.620 | No |
| rs55848061 | 7 | 3454639 | A/T | 0.095239 | 0.016353 | -0.115224 | 0.031723 | -0.039593 | 0.029507 | 0.007794 | 0.003930 | -0.024941 | 0.007885 | 0.007794 | 0.007203 | 33.918 | Yes |
| rs72703427 | 9 | 21494476 | T/C | -0.168677 | 0.035815 | 0.202594 | 0.072124 | 0.134101 | 0.068088 | -0.009189 | 0.008595 | -0.007606 | 0.017429 | 0.027088 | 0.016359 | 22.181 | No |
| rs75056252 | 18 | 65712339 | G/A | 0.216029 | 0.046772 | -0.269735 | 0.094080 | -0.168027 | 0.086904 | -0.021332 | 0.011176 | 0.016355 | 0.021963 | 0.021741 | 0.020628 | 21.333 | No |

**Table S139:** Cognitive performance → BMI (10 SNPs, 1 at the stricter selection threshold)

| | | | | Exposure | | | | | | Outcome | | | | | | | |
|---|---|---|---|---|---|---|---|---|---|---|---|---|---|---|---|---|---|
| SNP | Chr | Position (bp) | EA/OA | $\hat{\gamma}_o$ | SE | $\hat{\gamma}_f$ | SE | $\hat{\gamma}_m$ | SE | $\hat{\beta}_o$ | SE | $\hat{\beta}_f$ | SE | $\hat{\beta}_m$ | SE | $F$ | Strict |
| rs13432716 | 2 | 42167674 | C/T | -0.122979 | 0.026915 | 0.162526 | 0.052268 | 0.064386 | 0.048598 | 0.004279 | 0.016861 | 0.002225 | 0.033522 | -0.014990 | 0.031144 | 20.877 | No |
| rs10211399 | 2 | 105970891 | T/G | -0.112528 | 0.023826 | 0.163807 | 0.046258 | 0.054630 | 0.044379 | -0.005452 | 0.014762 | 0.002897 | 0.029949 | 0.020685 | 0.028202 | 22.306 | No |
| rs1975554 | 2 | 223540299 | C/T | 0.094808 | 0.020633 | -0.072727 | 0.040609 | -0.098797 | 0.037652 | 0.003827 | 0.012601 | 0.012659 | 0.025478 | -0.020318 | 0.023340 | 21.114 | No |
| rs4676797 | 3 | 120261365 | A/T | 0.361144 | 0.073837 | -0.493583 | 0.147820 | -0.217633 | 0.141824 | 0.086653 | 0.043992 | -0.057284 | 0.090518 | -0.114612 | 0.086228 | 23.923 | No |
| rs11733751 | 4 | 11638235 | T/G | 0.079931 | 0.016853 | -0.117963 | 0.033518 | -0.029178 | 0.030769 | -0.017029 | 0.010459 | 0.038915 | 0.021123 | 0.008776 | 0.019252 | 22.494 | No |
| rs6891113 | 5 | 81393118 | G/A | 0.077170 | 0.016511 | -0.047109 | 0.032328 | -0.091698 | 0.029681 | 0.013983 | 0.010103 | -0.028650 | 0.020442 | -0.003176 | 0.018594 | 21.845 | No |
| rs319589 | 5 | 134255333 | A/G | -0.072554 | 0.015604 | 0.058382 | 0.031063 | 0.093508 | 0.029639 | 0.001703 | 0.009675 | 0.013290 | 0.019715 | -0.011818 | 0.018419 | 21.620 | No |
| rs55848061 | 7 | 3454639 | A/T | 0.095239 | 0.016353 | -0.115224 | 0.031723 | -0.039593 | 0.029507 | 0.002305 | 0.010095 | -0.011656 | 0.020517 | 0.013314 | 0.018831 | 33.918 | Yes |
| rs72703427 | 9 | 21494476 | T/C | -0.168677 | 0.035815 | 0.202594 | 0.072124 | 0.134101 | 0.068088 | -0.019991 | 0.022277 | -0.003476 | 0.045549 | 0.035417 | 0.042779 | 22.181 | No |
| rs75056252 | 18 | 65712339 | G/A | 0.216029 | 0.046772 | -0.269735 | 0.094080 | -0.168027 | 0.086904 | -0.015622 | 0.028995 | 0.064720 | 0.057229 | -0.018243 | 0.053893 | 21.333 | No |

**Table S140:** Cognitive performance → Cigarettes per day (10 SNPs, 1 at the stricter selection threshold)

| | | | | Exposure | | | | | | Outcome | | | | | | | |
|---|---|---|---|---|---|---|---|---|---|---|---|---|---|---|---|---|---|
| SNP | Chr | Position (bp) | EA/OA | $\hat{\gamma}_o$ | SE | $\hat{\gamma}_f$ | SE | $\hat{\gamma}_m$ | SE | $\hat{\beta}_o$ | SE | $\hat{\beta}_f$ | SE | $\hat{\beta}_m$ | SE | $F$ | Strict |
| rs13432716 | 2 | 42167674 | C/T | -0.122979 | 0.026915 | 0.162526 | 0.052268 | 0.064386 | 0.048598 | 0.013515 | 0.031242 | -0.075920 | 0.071227 | 0.014824 | 0.065861 | 20.877 | No |
| rs10211399 | 2 | 105970891 | T/G | -0.112528 | 0.023826 | 0.163807 | 0.046258 | 0.054630 | 0.044379 | -0.034081 | 0.027586 | 0.076162 | 0.058006 | -0.012558 | 0.054666 | 22.306 | No |
| rs1975554 | 2 | 223540299 | C/T | 0.094808 | 0.020633 | -0.072727 | 0.040609 | -0.098797 | 0.037652 | -0.010844 | 0.023395 | 0.042300 | 0.050148 | -0.014650 | 0.045694 | 21.114 | No |
| rs4676797 | 3 | 120261365 | A/T | 0.361144 | 0.073837 | -0.493583 | 0.147820 | -0.217633 | 0.141824 | 0.002197 | 0.085404 | 0.142394 | 0.188005 | -0.128424 | 0.179435 | 23.923 | No |
| rs11733751 | 4 | 11638235 | T/G | 0.079931 | 0.016853 | -0.117963 | 0.033518 | -0.029178 | 0.030769 | -0.002421 | 0.019721 | 0.000673 | 0.041625 | 0.002929 | 0.037631 | 22.494 | No |
| rs6891113 | 5 | 81393118 | G/A | 0.077170 | 0.016511 | -0.047109 | 0.032328 | -0.091698 | 0.029681 | -0.005466 | 0.019049 | 0.011848 | 0.040304 | -0.007641 | 0.036319 | 21.845 | No |
| rs319589 | 5 | 134255333 | A/G | -0.072554 | 0.015604 | 0.058382 | 0.031063 | 0.093508 | 0.029639 | -0.019250 | 0.018017 | 0.062683 | 0.038772 | -0.027458 | 0.036162 | 21.620 | No |
| rs55848061 | 7 | 3454639 | A/T | 0.095239 | 0.016353 | -0.115224 | 0.031723 | -0.039593 | 0.029507 | -0.027561 | 0.018900 | 0.038670 | 0.040281 | 0.004967 | 0.037221 | 33.918 | Yes |
| rs72703427 | 9 | 21494476 | T/C | -0.168677 | 0.035815 | 0.202594 | 0.072124 | 0.134101 | 0.068088 | -0.012782 | 0.041804 | 0.002729 | 0.090016 | 0.005364 | 0.084639 | 22.181 | No |
| rs75056252 | 18 | 65712339 | G/A | 0.216029 | 0.046772 | -0.269735 | 0.094080 | -0.168027 | 0.086904 | -0.019675 | 0.053085 | 0.164555 | 0.117614 | -0.061979 | 0.113021 | 21.333 | No |

**Table S141:** Cognitive performance → Depressive symptoms (10 SNPs, 1 at the stricter selection threshold)

| | | | | Exposure | | | | | | Outcome | | | | | | | |
|---|---|---|---|---|---|---|---|---|---|---|---|---|---|---|---|---|---|
| SNP | Chr | Position (bp) | EA/OA | $\hat{\gamma}_o$ | SE | $\hat{\gamma}_f$ | SE | $\hat{\gamma}_m$ | SE | $\hat{\beta}_o$ | SE | $\hat{\beta}_f$ | SE | $\hat{\beta}_m$ | SE | $F$ | Strict |
| rs13432716 | 2 | 42167674 | C/T | -0.122979 | 0.026915 | 0.162526 | 0.052268 | 0.064386 | 0.048598 | -0.014432 | 0.017972 | 0.081977 | 0.035696 | -0.052477 | 0.033130 | 20.877 | No |
| rs10211399 | 2 | 105970891 | T/G | -0.112528 | 0.023826 | 0.163807 | 0.046258 | 0.054630 | 0.044379 | 0.011805 | 0.015815 | -0.043454 | 0.031846 | 0.026764 | 0.029848 | 22.306 | No |
| rs1975554 | 2 | 223540299 | C/T | 0.094808 | 0.020633 | -0.072727 | 0.040609 | -0.098797 | 0.037652 | -0.005336 | 0.013569 | 0.023454 | 0.027134 | -0.026932 | 0.024796 | 21.114 | No |
| rs4676797 | 3 | 120261365 | A/T | 0.361144 | 0.073837 | -0.493583 | 0.147820 | -0.217633 | 0.141824 | -0.060072 | 0.047243 | 0.126782 | 0.096060 | 0.016284 | 0.091680 | 23.923 | No |
| rs11733751 | 4 | 11638235 | T/G | 0.079931 | 0.016853 | -0.117963 | 0.033518 | -0.029178 | 0.030769 | -0.010305 | 0.011319 | -0.004130 | 0.022553 | 0.026129 | 0.020503 | 22.494 | No |
| rs6891113 | 5 | 81393118 | G/A | 0.077170 | 0.016511 | -0.047109 | 0.032328 | -0.091698 | 0.029681 | 0.015977 | 0.010894 | -0.027081 | 0.021774 | 0.000874 | 0.019727 | 21.845 | No |
| rs319589 | 5 | 134255333 | A/G | -0.072554 | 0.015604 | 0.058382 | 0.031063 | 0.093508 | 0.029639 | -0.000980 | 0.010351 | -0.024970 | 0.020891 | 0.024989 | 0.019495 | 21.620 | No |
| rs55848061 | 7 | 3454639 | A/T | 0.095239 | 0.016353 | -0.115224 | 0.031723 | -0.039593 | 0.029507 | -0.011523 | 0.010929 | -0.008486 | 0.021908 | 0.025729 | 0.020001 | 33.918 | Yes |
| rs72703427 | 9 | 21494476 | T/C | -0.168677 | 0.035815 | 0.202594 | 0.072124 | 0.134101 | 0.068088 | 0.002332 | 0.023821 | -0.007079 | 0.048419 | -0.005421 | 0.045278 | 22.181 | No |
| rs75056252 | 18 | 65712339 | G/A | 0.216029 | 0.046772 | -0.269735 | 0.094080 | -0.168027 | 0.086904 | 0.026289 | 0.031076 | -0.071184 | 0.060985 | 0.014632 | 0.057050 | 21.333 | No |

**Table S142:** Cognitive performance → Diastolic blood pressure (10 SNPs, 1 at the stricter selection threshold)

| | | | | Exposure | | | | | | Outcome | | | | | | | |
|---|---|---|---|---|---|---|---|---|---|---|---|---|---|---|---|---|---|
| SNP | Chr | Position (bp) | EA/OA | $\hat{\gamma}_o$ | SE | $\hat{\gamma}_f$ | SE | $\hat{\gamma}_m$ | SE | $\hat{\beta}_o$ | SE | $\hat{\beta}_f$ | SE | $\hat{\beta}_m$ | SE | $F$ | Strict |
| rs13432716 | 2 | 42167674 | C/T | -0.122979 | 0.026915 | 0.162526 | 0.052268 | 0.064386 | 0.048598 | -0.025024 | 0.017435 | 0.018718 | 0.034791 | 0.024619 | 0.032366 | 20.877 | No |
| rs10211399 | 2 | 105970891 | T/G | -0.112528 | 0.023826 | 0.163807 | 0.046258 | 0.054630 | 0.044379 | -0.009082 | 0.015255 | 0.026662 | 0.031072 | -0.002384 | 0.029258 | 22.306 | No |
| rs1975554 | 2 | 223540299 | C/T | 0.094808 | 0.020633 | -0.072727 | 0.040609 | -0.098797 | 0.037652 | 0.013990 | 0.013043 | -0.014815 | 0.026431 | -0.012439 | 0.024212 | 21.114 | No |
| rs4676797 | 3 | 120261365 | A/T | 0.361144 | 0.073837 | -0.493583 | 0.147820 | -0.217633 | 0.141824 | 0.055452 | 0.045395 | -0.076653 | 0.093943 | -0.025785 | 0.089635 | 23.923 | No |
| rs11733751 | 4 | 11638235 | T/G | 0.079931 | 0.016853 | -0.117963 | 0.033518 | -0.029178 | 0.030769 | -0.000704 | 0.010838 | 0.035624 | 0.021909 | -0.030630 | 0.019955 | 22.494 | No |
| rs6891113 | 5 | 81393118 | G/A | 0.077170 | 0.016511 | -0.047109 | 0.032328 | -0.091698 | 0.029681 | 0.010916 | 0.010480 | -0.041608 | 0.021219 | 0.017708 | 0.019293 | 21.845 | No |
| rs319589 | 5 | 134255333 | A/G | -0.072554 | 0.015604 | 0.058382 | 0.031063 | 0.093508 | 0.029639 | -0.004891 | 0.010000 | 0.004574 | 0.020418 | 0.003735 | 0.019082 | 21.620 | No |
| rs55848061 | 7 | 3454639 | A/T | 0.095239 | 0.016353 | -0.115224 | 0.031723 | -0.039593 | 0.029507 | -0.011616 | 0.010474 | 0.017346 | 0.021318 | 0.001351 | 0.019535 | 33.918 | Yes |
| rs72703427 | 9 | 21494476 | T/C | -0.168677 | 0.035815 | 0.202594 | 0.072124 | 0.134101 | 0.068088 | -0.010006 | 0.023074 | 0.023927 | 0.047323 | 0.005714 | 0.044472 | 22.181 | No |
| rs75056252 | 18 | 65712339 | G/A | 0.216029 | 0.046772 | -0.269735 | 0.094080 | -0.168027 | 0.086904 | 0.000209 | 0.030037 | 0.031497 | 0.059521 | -0.014537 | 0.055952 | 21.333 | No |

**Table S143:** Cognitive performance → Drinks per week (10 SNPs, 1 at the stricter selection threshold)

| | | | | Exposure | | | | | | Outcome | | | | | | | |
|---|---|---|---|---|---|---|---|---|---|---|---|---|---|---|---|---|---|
| SNP | Chr | Position (bp) | EA/OA | $\hat{\gamma}_o$ | SE | $\hat{\gamma}_f$ | SE | $\hat{\gamma}_m$ | SE | $\hat{\beta}_o$ | SE | $\hat{\beta}_f$ | SE | $\hat{\beta}_m$ | SE | $F$ | Strict |
| rs13432716 | 2 | 42167674 | C/T | -0.122979 | 0.026915 | 0.162526 | 0.052268 | 0.064386 | 0.048598 | 0.008699 | 0.030057 | -0.008128 | 0.058347 | -0.020040 | 0.055079 | 20.877 | No |
| rs10211399 | 2 | 105970891 | T/G | -0.112528 | 0.023826 | 0.163807 | 0.046258 | 0.054630 | 0.044379 | 0.005472 | 0.026624 | -0.025614 | 0.054085 | 0.002337 | 0.051758 | 22.306 | No |
| rs1975554 | 2 | 223540299 | C/T | 0.094808 | 0.020633 | -0.072727 | 0.040609 | -0.098797 | 0.037652 | 0.035226 | 0.023118 | -0.023553 | 0.046822 | -0.049579 | 0.042447 | 21.114 | No |
| rs4676797 | 3 | 120261365 | A/T | 0.361144 | 0.073837 | -0.493583 | 0.147820 | -0.217633 | 0.141824 | 0.067282 | 0.081246 | 0.065323 | 0.160549 | -0.150656 | 0.150985 | 23.923 | No |
| rs11733751 | 4 | 11638235 | T/G | 0.079931 | 0.016853 | -0.117963 | 0.033518 | -0.029178 | 0.030769 | 0.010597 | 0.019255 | -0.010052 | 0.037677 | -0.021252 | 0.034429 | 22.494 | No |
| rs6891113 | 5 | 81393118 | G/A | 0.077170 | 0.016511 | -0.047109 | 0.032328 | -0.091698 | 0.029681 | -0.004450 | 0.018524 | 0.036049 | 0.037307 | -0.020394 | 0.034101 | 21.845 | No |
| rs319589 | 5 | 134255333 | A/G | -0.072554 | 0.015604 | 0.058382 | 0.031063 | 0.093508 | 0.029639 | 0.006281 | 0.017605 | 0.001372 | 0.035863 | -0.021359 | 0.033906 | 21.620 | No |
| rs55848061 | 7 | 3454639 | A/T | 0.095239 | 0.016353 | -0.115224 | 0.031723 | -0.039593 | 0.029507 | -0.019628 | 0.018716 | -0.045694 | 0.037193 | 0.088730 | 0.033939 | 33.918 | Yes |
| rs72703427 | 9 | 21494476 | T/C | -0.168677 | 0.035815 | 0.202594 | 0.072124 | 0.134101 | 0.068088 | 0.011821 | 0.039366 | 0.113306 | 0.080639 | -0.156597 | 0.074964 | 22.181 | No |
| rs75056252 | 18 | 65712339 | G/A | 0.216029 | 0.046772 | -0.269735 | 0.094080 | -0.168027 | 0.086904 | -0.006946 | 0.054965 | 0.091359 | 0.108055 | -0.027002 | 0.098267 | 21.333 | No |

**Table S144:** Cognitive performance $\rightarrow$ Eczema (10 SNPs, 1 at the stricter selection threshold)

| | | | | Exposure | | | | | | Outcome | | | | | | | |
|---|---|---|---|---|---|---|---|---|---|---|---|---|---|---|---|---|---|
| SNP | Chr | Position (bp) | EA/OA | $\hat{\gamma}_o$ | SE | $\hat{\gamma}_f$ | SE | $\hat{\gamma}_m$ | SE | $\hat{\beta}_o$ | SE | $\hat{\beta}_f$ | SE | $\hat{\beta}_m$ | SE | $F$ | Strict |
| rs13432716 | 2 | 42167674 | C/T | -0.122979 | 0.026915 | 0.162526 | 0.052268 | 0.064386 | 0.048598 | -0.006920 | 0.003231 | 0.014302 | 0.006360 | -0.001121 | 0.005921 | 20.877 | No |
| rs10211399 | 2 | 105970891 | T/G | -0.112528 | 0.023826 | 0.163807 | 0.046258 | 0.054630 | 0.044379 | -0.001647 | 0.002829 | 0.008633 | 0.005727 | -0.006378 | 0.005361 | 22.306 | No |
| rs1975554 | 2 | 223540299 | C/T | 0.094808 | 0.020633 | -0.072727 | 0.040609 | -0.098797 | 0.037652 | -0.000532 | 0.002426 | 0.008865 | 0.004865 | -0.007753 | 0.004428 | 21.114 | No |
| rs4676797 | 3 | 120261365 | A/T | 0.361144 | 0.073837 | -0.493583 | 0.147820 | -0.217633 | 0.141824 | 0.005705 | 0.008424 | -0.009244 | 0.017319 | -0.005368 | 0.016556 | 23.923 | No |
| rs11733751 | 4 | 11638235 | T/G | 0.079931 | 0.016853 | -0.117963 | 0.033518 | -0.029178 | 0.030769 | -0.000616 | 0.002021 | 0.005030 | 0.004030 | -0.004298 | 0.003659 | 22.494 | No |
| rs6891113 | 5 | 81393118 | G/A | 0.077170 | 0.016511 | -0.047109 | 0.032328 | -0.091698 | 0.029681 | 0.000872 | 0.001954 | -0.005041 | 0.003897 | 0.004309 | 0.003521 | 21.845 | No |
| rs319589 | 5 | 134255333 | A/G | -0.072554 | 0.015604 | 0.058382 | 0.031063 | 0.093508 | 0.029639 | -0.000683 | 0.001850 | 0.002357 | 0.003741 | -0.001416 | 0.003486 | 21.620 | No |
| rs55848061 | 7 | 3454639 | A/T | 0.095239 | 0.016353 | -0.115224 | 0.031723 | -0.039593 | 0.029507 | -0.001733 | 0.001957 | 0.003485 | 0.003921 | 0.001484 | 0.003580 | 33.918 | Yes |
| rs72703427 | 9 | 21494476 | T/C | -0.168677 | 0.035815 | 0.202594 | 0.072124 | 0.134101 | 0.068088 | -0.004630 | 0.004260 | 0.014077 | 0.008577 | -0.006076 | 0.008037 | 22.181 | No |
| rs75056252 | 18 | 65712339 | G/A | 0.216029 | 0.046772 | -0.269735 | 0.094080 | -0.168027 | 0.086904 | -0.009827 | 0.005539 | 0.008735 | 0.010875 | 0.008691 | 0.010204 | 21.333 | No |

**Table S145:** Cognitive performance $\rightarrow$ Educational attainment (10 SNPs, 1 at the stricter selection threshold)

| | | | | Exposure | | | | | | Outcome | | | | | | | |
|---|---|---|---|---|---|---|---|---|---|---|---|---|---|---|---|---|---|
| SNP | Chr | Position (bp) | EA/OA | $\hat{\gamma}_o$ | SE | $\hat{\gamma}_f$ | SE | $\hat{\gamma}_m$ | SE | $\hat{\beta}_o$ | SE | $\hat{\beta}_f$ | SE | $\hat{\beta}_m$ | SE | $F$ | Strict |
| rs13432716 | 2 | 42167674 | C/T | -0.122979 | 0.026915 | 0.162526 | 0.052268 | 0.064386 | 0.048598 | -0.049700 | 0.016023 | 0.013056 | 0.031488 | 0.084809 | 0.029258 | 20.877 | No |
| rs10211399 | 2 | 105970891 | T/G | -0.112528 | 0.023826 | 0.163807 | 0.046258 | 0.054630 | 0.044379 | -0.007375 | 0.013976 | 0.011976 | 0.028027 | -0.005223 | 0.026479 | 22.306 | No |
| rs1975554 | 2 | 223540299 | C/T | 0.094808 | 0.020633 | -0.072727 | 0.040609 | -0.098797 | 0.037652 | 0.006699 | 0.011910 | -0.022796 | 0.023842 | 0.018161 | 0.021900 | 21.114 | No |
| rs4676797 | 3 | 120261365 | A/T | 0.361144 | 0.073837 | -0.493583 | 0.147820 | -0.217633 | 0.141824 | -0.001950 | 0.041752 | -0.042539 | 0.084874 | 0.018743 | 0.081134 | 23.923 | No |
| rs11733751 | 4 | 11638235 | T/G | 0.079931 | 0.016853 | -0.117963 | 0.033518 | -0.029178 | 0.030769 | 0.008309 | 0.009868 | 0.018654 | 0.019753 | -0.037972 | 0.018035 | 22.494 | No |
| rs6891113 | 5 | 81393118 | G/A | 0.077170 | 0.016511 | -0.047109 | 0.032328 | -0.091698 | 0.029681 | 0.022418 | 0.009547 | -0.033240 | 0.019147 | -0.003756 | 0.017460 | 21.845 | No |
| rs319589 | 5 | 134255333 | A/G | -0.072554 | 0.015604 | 0.058382 | 0.031063 | 0.093508 | 0.029639 | -0.006575 | 0.009201 | 0.030722 | 0.018511 | -0.017419 | 0.017309 | 21.620 | No |
| rs55848061 | 7 | 3454639 | A/T | 0.095239 | 0.016353 | -0.115224 | 0.031723 | -0.039593 | 0.029507 | 0.035499 | 0.009517 | -0.029575 | 0.019168 | -0.015888 | 0.017655 | 33.918 | Yes |
| rs72703427 | 9 | 21494476 | T/C | -0.168677 | 0.035815 | 0.202594 | 0.072124 | 0.134101 | 0.068088 | -0.051929 | 0.021163 | 0.102311 | 0.042846 | -0.010240 | 0.040392 | 22.181 | No |
| rs75056252 | 18 | 65712339 | G/A | 0.216029 | 0.046772 | -0.269735 | 0.094080 | -0.168027 | 0.086904 | 0.045743 | 0.027554 | -0.002909 | 0.054000 | -0.095046 | 0.050839 | 21.333 | No |

**Table S146:** Cognitive performance $\rightarrow$ Ever smoked (10 SNPs, 1 at the stricter selection threshold)

| | | | | Exposure | | | | | | Outcome | | | | | | | |
|---|---|---|---|---|---|---|---|---|---|---|---|---|---|---|---|---|---|
| SNP | Chr | Position (bp) | EA/OA | $\hat{\gamma}_o$ | SE | $\hat{\gamma}_f$ | SE | $\hat{\gamma}_m$ | SE | $\hat{\beta}_o$ | SE | $\hat{\beta}_f$ | SE | $\hat{\beta}_m$ | SE | $F$ | Strict |
| rs13432716 | 2 | 42167674 | C/T | -0.122979 | 0.026915 | 0.162526 | 0.052268 | 0.064386 | 0.048598 | -0.002735 | 0.008562 | 0.026646 | 0.017097 | -0.022552 | 0.015889 | 20.877 | No |
| rs10211399 | 2 | 105970891 | T/G | -0.112528 | 0.023826 | 0.163807 | 0.046258 | 0.054630 | 0.044379 | -0.007139 | 0.007507 | 0.001205 | 0.015266 | 0.007866 | 0.014369 | 22.306 | No |
| rs1975554 | 2 | 223540299 | C/T | 0.094808 | 0.020633 | -0.072727 | 0.040609 | -0.098797 | 0.037652 | 0.002684 | 0.006416 | -0.003994 | 0.013021 | -0.000842 | 0.011910 | 21.114 | No |
| rs4676797 | 3 | 120261365 | A/T | 0.361144 | 0.073837 | -0.493583 | 0.147820 | -0.217633 | 0.141824 | -0.021620 | 0.022415 | 0.067112 | 0.046088 | -0.029702 | 0.043728 | 23.923 | No |
| rs11733751 | 4 | 11638235 | T/G | 0.079931 | 0.016853 | -0.117963 | 0.033518 | -0.029178 | 0.030769 | 0.003347 | 0.005338 | 0.012675 | 0.010779 | -0.013905 | 0.009807 | 22.494 | No |
| rs6891113 | 5 | 81393118 | G/A | 0.077170 | 0.016511 | -0.047109 | 0.032328 | -0.091698 | 0.029681 | 0.004727 | 0.005155 | 0.007535 | 0.010449 | -0.019377 | 0.009489 | 21.845 | No |
| rs319589 | 5 | 134255333 | A/G | -0.072554 | 0.015604 | 0.058382 | 0.031063 | 0.093508 | 0.029639 | 0.002503 | 0.004912 | 0.001810 | 0.010039 | -0.007484 | 0.009372 | 21.620 | No |
| rs55848061 | 7 | 3454639 | A/T | 0.095239 | 0.016353 | -0.115224 | 0.031723 | -0.039593 | 0.029507 | -0.001835 | 0.005156 | -0.020133 | 0.010485 | 0.008434 | 0.009599 | 33.918 | Yes |
| rs72703427 | 9 | 21494476 | T/C | -0.168677 | 0.035815 | 0.202594 | 0.072124 | 0.134101 | 0.068088 | -0.006831 | 0.011318 | 0.018240 | 0.023239 | -0.010231 | 0.021807 | 22.181 | No |
| rs75056252 | 18 | 65712339 | G/A | 0.216029 | 0.046772 | -0.269735 | 0.094080 | -0.168027 | 0.086904 | 0.006745 | 0.014748 | -0.015564 | 0.029190 | 0.017764 | 0.027474 | 21.333 | No |

**Table S147:** Cognitive performance $\rightarrow$ Ever used cannabis (10 SNPs, 1 at the stricter selection threshold)

| | | | | Exposure | | | | | | Outcome | | | | | | | |
|---|---|---|---|---|---|---|---|---|---|---|---|---|---|---|---|---|---|
| SNP | Chr | Position (bp) | EA/OA | $\hat{\gamma}_o$ | SE | $\hat{\gamma}_f$ | SE | $\hat{\gamma}_m$ | SE | $\hat{\beta}_o$ | SE | $\hat{\beta}_f$ | SE | $\hat{\beta}_m$ | SE | $F$ | Strict |
| rs13432716 | 2 | 42167674 | C/T | -0.122979 | 0.026915 | 0.162526 | 0.052268 | 0.064386 | 0.048598 | -0.006054 | 0.011731 | 0.028897 | 0.022837 | -0.021868 | 0.021558 | 20.877 | No |
| rs10211399 | 2 | 105970891 | T/G | -0.112528 | 0.023826 | 0.163807 | 0.046258 | 0.054630 | 0.044379 | -0.007736 | 0.010406 | 0.004281 | 0.021188 | 0.009957 | 0.020295 | 22.306 | No |
| rs1975554 | 2 | 223540299 | C/T | 0.094808 | 0.020633 | -0.072727 | 0.040609 | -0.098797 | 0.037652 | -0.008508 | 0.009015 | 0.023785 | 0.018319 | -0.008029 | 0.016625 | 21.114 | No |
| rs4676797 | 3 | 120261365 | A/T | 0.361144 | 0.073837 | -0.493583 | 0.147820 | -0.217633 | 0.141824 | 0.024688 | 0.031770 | -0.083675 | 0.062838 | 0.042850 | 0.059137 | 23.923 | No |
| rs11733751 | 4 | 11638235 | T/G | 0.079931 | 0.016853 | -0.117963 | 0.033518 | -0.029178 | 0.030769 | 0.020840 | 0.007510 | -0.010630 | 0.014739 | -0.031066 | 0.013478 | 22.494 | No |
| rs6891113 | 5 | 81393118 | G/A | 0.077170 | 0.016511 | -0.047109 | 0.032328 | -0.091698 | 0.029681 | 0.016346 | 0.007221 | -0.041034 | 0.014601 | 0.008079 | 0.013350 | 21.845 | No |
| rs319589 | 5 | 134255333 | A/G | -0.072554 | 0.015604 | 0.058382 | 0.031063 | 0.093508 | 0.029639 | 0.017118 | 0.006871 | -0.009061 | 0.014044 | -0.021095 | 0.013285 | 21.620 | No |
| rs55848061 | 7 | 3454639 | A/T | 0.095239 | 0.016353 | -0.115224 | 0.031723 | -0.039593 | 0.029507 | -0.009385 | 0.007296 | 0.004294 | 0.014560 | 0.004747 | 0.013295 | 33.918 | Yes |
| rs72703427 | 9 | 21494476 | T/C | -0.168677 | 0.035815 | 0.202594 | 0.072124 | 0.134101 | 0.068088 | -0.009066 | 0.015364 | -0.017247 | 0.031555 | 0.020228 | 0.029340 | 22.181 | No |
| rs75056252 | 18 | 65712339 | G/A | 0.216029 | 0.046772 | -0.269735 | 0.094080 | -0.168027 | 0.086904 | 0.009612 | 0.021457 | -0.062178 | 0.042416 | 0.038059 | 0.038591 | 21.333 | No |

**Table S148:** Cognitive performance $\rightarrow$ $\text{FEV}_1$ (10 SNPs, 1 at the stricter selection threshold)

| | | | | Exposure | | | | | | Outcome | | | | | | | |
|---|---|---|---|---|---|---|---|---|---|---|---|---|---|---|---|---|---|
| SNP | Chr | Position (bp) | EA/OA | $\hat{\gamma}_o$ | SE | $\hat{\gamma}_f$ | SE | $\hat{\gamma}_m$ | SE | $\hat{\beta}_o$ | SE | $\hat{\beta}_f$ | SE | $\hat{\beta}_m$ | SE | $F$ | Strict |
| rs13432716 | 2 | 42167674 | C/T | -0.122979 | 0.026915 | 0.162526 | 0.052268 | 0.064386 | 0.048598 | -0.022771 | 0.016198 | 0.029288 | 0.032032 | 0.029918 | 0.029686 | 20.877 | No |
| rs10211399 | 2 | 105970891 | T/G | -0.112528 | 0.023826 | 0.163807 | 0.046258 | 0.054630 | 0.044379 | 0.012559 | 0.014209 | -0.013087 | 0.028612 | -0.008320 | 0.026916 | 22.306 | No |
| rs1975554 | 2 | 223540299 | C/T | 0.094808 | 0.020633 | -0.072727 | 0.040609 | -0.098797 | 0.037652 | 0.015816 | 0.012138 | 0.005916 | 0.024388 | -0.030878 | 0.022248 | 21.114 | No |
| rs4676797 | 3 | 120261365 | A/T | 0.361144 | 0.073837 | -0.493583 | 0.147820 | -0.217633 | 0.141824 | 0.039891 | 0.042049 | -0.022711 | 0.086522 | -0.057122 | 0.082033 | 23.923 | No |
| rs11733751 | 4 | 11638235 | T/G | 0.079931 | 0.016853 | -0.117963 | 0.033518 | -0.029178 | 0.030769 | -0.005448 | 0.010101 | 0.018286 | 0.020157 | -0.010979 | 0.018322 | 22.494 | No |
| rs6891113 | 5 | 81393118 | G/A | 0.077170 | 0.016511 | -0.047109 | 0.032328 | -0.091698 | 0.029681 | -0.014947 | 0.009744 | 0.019420 | 0.019564 | 0.006580 | 0.017763 | 21.845 | No |
| rs319589 | 5 | 134255333 | A/G | -0.072554 | 0.015604 | 0.058382 | 0.031063 | 0.093508 | 0.029639 | -0.015014 | 0.009287 | 0.037052 | 0.018723 | -0.018351 | 0.017457 | 21.620 | No |
| rs55848061 | 7 | 3454639 | A/T | 0.095239 | 0.016353 | -0.115224 | 0.031723 | -0.039593 | 0.029507 | -0.010566 | 0.009754 | 0.033690 | 0.019631 | -0.012879 | 0.017977 | 33.918 | Yes |
| rs72703427 | 9 | 21494476 | T/C | -0.168677 | 0.035815 | 0.202594 | 0.072124 | 0.134101 | 0.068088 | -0.016800 | 0.021344 | 0.054172 | 0.043182 | -0.022389 | 0.040478 | 22.181 | No |
| rs75056252 | 18 | 65712339 | G/A | 0.216029 | 0.046772 | -0.269735 | 0.094080 | -0.168027 | 0.086904 | 0.012441 | 0.027756 | -0.063627 | 0.054073 | 0.027059 | 0.050982 | 21.333 | No |

**Table S149:** Cognitive performance $\rightarrow$ Hay fever (10 SNPs, 1 at the stricter selection threshold)

| | | | | Exposure | | | | | | Outcome | | | | | | | |
|---|---|---|---|---|---|---|---|---|---|---|---|---|---|---|---|---|---|
| SNP | Chr | Position (bp) | EA/OA | $\hat{\gamma}_o$ | SE | $\hat{\gamma}_f$ | SE | $\hat{\gamma}_m$ | SE | $\hat{\beta}_o$ | SE | $\hat{\beta}_f$ | SE | $\hat{\beta}_m$ | SE | $F$ | Strict |
| rs13432716 | 2 | 42167674 | C/T | -0.122979 | 0.026915 | 0.162526 | 0.052268 | 0.064386 | 0.048598 | -0.004866 | 0.007039 | 0.008098 | 0.014314 | 0.006195 | 0.013412 | 20.877 | No |
| rs10211399 | 2 | 105970891 | T/G | -0.112528 | 0.023826 | 0.163807 | 0.046258 | 0.054630 | 0.044379 | -0.000776 | 0.006171 | -0.011623 | 0.012698 | 0.006295 | 0.012018 | 22.306 | No |
| rs1975554 | 2 | 223540299 | C/T | 0.094808 | 0.020633 | -0.072727 | 0.040609 | -0.098797 | 0.037652 | -0.002805 | 0.005289 | 0.010477 | 0.010851 | 0.000481 | 0.009989 | 21.114 | No |
| rs4676797 | 3 | 120261365 | A/T | 0.361144 | 0.073837 | -0.493583 | 0.147820 | -0.217633 | 0.141824 | -0.012283 | 0.018262 | -0.019773 | 0.037816 | 0.032027 | 0.036459 | 23.923 | No |
| rs11733751 | 4 | 11638235 | T/G | 0.079931 | 0.016853 | -0.117963 | 0.033518 | -0.029178 | 0.030769 | 0.001729 | 0.004384 | -0.009602 | 0.008989 | 0.004372 | 0.008208 | 22.494 | No |
| rs6891113 | 5 | 81393118 | G/A | 0.077170 | 0.016511 | -0.047109 | 0.032328 | -0.091698 | 0.029681 | -0.001499 | 0.004237 | -0.003605 | 0.008634 | 0.010338 | 0.007887 | 21.845 | No |
| rs319589 | 5 | 134255333 | A/G | -0.072554 | 0.015604 | 0.058382 | 0.031063 | 0.093508 | 0.029639 | -0.006227 | 0.004026 | 0.003675 | 0.008337 | 0.007794 | 0.007800 | 21.620 | No |
| rs55848061 | 7 | 3454639 | A/T | 0.095239 | 0.016353 | -0.115224 | 0.031723 | -0.039593 | 0.029507 | 0.000504 | 0.004251 | -0.000711 | 0.008729 | -0.001931 | 0.008015 | 33.918 | Yes |
| rs72703427 | 9 | 21494476 | T/C | -0.168677 | 0.035815 | 0.202594 | 0.072124 | 0.134101 | 0.068088 | 0.009230 | 0.009385 | -0.003450 | 0.019614 | -0.012175 | 0.018378 | 22.181 | No |
| rs75056252 | 18 | 65712339 | G/A | 0.216029 | 0.046772 | -0.269735 | 0.094080 | -0.168027 | 0.086904 | -0.014709 | 0.012075 | 0.014270 | 0.024372 | 0.006417 | 0.022847 | 21.333 | No |

**Table S150:** Cognitive performance $\rightarrow$ HDL cholesterol (10 SNPs, 1 at the stricter selection threshold)

| | | | | Exposure | | | | | | Outcome | | | | | | | |
|---|---|---|---|---|---|---|---|---|---|---|---|---|---|---|---|---|---|
| SNP | Chr | Position (bp) | EA/OA | $\hat{\gamma}_o$ | SE | $\hat{\gamma}_f$ | SE | $\hat{\gamma}_m$ | SE | $\hat{\beta}_o$ | SE | $\hat{\beta}_f$ | SE | $\hat{\beta}_m$ | SE | $F$ | Strict |
| rs13432716 | 2 | 42167674 | C/T | -0.122979 | 0.026915 | 0.162526 | 0.052268 | 0.064386 | 0.048598 | -0.020149 | 0.018290 | 0.031038 | 0.036201 | 0.016271 | 0.033767 | 20.877 | No |
| rs10211399 | 2 | 105970891 | T/G | -0.112528 | 0.023826 | 0.163807 | 0.046258 | 0.054630 | 0.044379 | 0.029082 | 0.016003 | -0.057271 | 0.032541 | -0.004937 | 0.030675 | 22.306 | No |
| rs1975554 | 2 | 223540299 | C/T | 0.094808 | 0.020633 | -0.072727 | 0.040609 | -0.098797 | 0.037652 | 0.002441 | 0.013706 | 0.033537 | 0.027732 | -0.033218 | 0.025466 | 21.114 | No |
| rs4676797 | 3 | 120261365 | A/T | 0.361144 | 0.073837 | -0.493583 | 0.147820 | -0.217633 | 0.141824 | -0.036983 | 0.047963 | 0.089542 | 0.099637 | -0.016034 | 0.094661 | 23.923 | No |
| rs11733751 | 4 | 11638235 | T/G | 0.079931 | 0.016853 | -0.117963 | 0.033518 | -0.029178 | 0.030769 | 0.011644 | 0.011364 | -0.028414 | 0.022953 | 0.002478 | 0.020930 | 22.494 | No |
| rs6891113 | 5 | 81393118 | G/A | 0.077170 | 0.016511 | -0.047109 | 0.032328 | -0.091698 | 0.029681 | 0.009044 | 0.010995 | -0.015362 | 0.022146 | 0.004359 | 0.020135 | 21.845 | No |
| rs319589 | 5 | 134255333 | A/G | -0.072554 | 0.015604 | 0.058382 | 0.031063 | 0.093508 | 0.029639 | -0.030105 | 0.010476 | 0.038899 | 0.021397 | 0.008969 | 0.020028 | 21.620 | No |
| rs55848061 | 7 | 3454639 | A/T | 0.095239 | 0.016353 | -0.115224 | 0.031723 | -0.039593 | 0.029507 | 0.019622 | 0.010972 | -0.038620 | 0.022305 | 0.005175 | 0.020446 | 33.918 | Yes |
| rs72703427 | 9 | 21494476 | T/C | -0.168677 | 0.035815 | 0.202594 | 0.072124 | 0.134101 | 0.068088 | 0.010422 | 0.024166 | -0.033787 | 0.049699 | 0.000667 | 0.046913 | 22.181 | No |
| rs75056252 | 18 | 65712339 | G/A | 0.216029 | 0.046772 | -0.269735 | 0.094080 | -0.168027 | 0.086904 | 0.079573 | 0.031150 | -0.085448 | 0.061201 | -0.055887 | 0.057733 | 21.333 | No |

**Table S151:** Cognitive performance $\rightarrow$ Height (10 SNPs, 1 at the stricter selection threshold)

| | | | | Exposure | | | | | | Outcome | | | | | | | |
|---|---|---|---|---|---|---|---|---|---|---|---|---|---|---|---|---|---|
| SNP | Chr | Position (bp) | EA/OA | $\hat{\gamma}_o$ | SE | $\hat{\gamma}_f$ | SE | $\hat{\gamma}_m$ | SE | $\hat{\beta}_o$ | SE | $\hat{\beta}_f$ | SE | $\hat{\beta}_m$ | SE | $F$ | Strict |
| rs13432716 | 2 | 42167674 | C/T | -0.122979 | 0.026915 | 0.162526 | 0.052268 | 0.064386 | 0.048598 | -0.014434 | 0.014481 | 0.042509 | 0.028176 | -0.017079 | 0.026180 | 20.877 | No |
| rs10211399 | 2 | 105970891 | T/G | -0.112528 | 0.023826 | 0.163807 | 0.046258 | 0.054630 | 0.044379 | 0.022674 | 0.012628 | 0.014704 | 0.025014 | -0.042747 | 0.023707 | 22.306 | No |
| rs1975554 | 2 | 223540299 | C/T | 0.094808 | 0.020633 | -0.072727 | 0.040609 | -0.098797 | 0.037652 | 0.012412 | 0.010739 | -0.019004 | 0.021289 | -0.001387 | 0.019614 | 21.114 | No |
| rs4676797 | 3 | 120261365 | A/T | 0.361144 | 0.073837 | -0.493583 | 0.147820 | -0.217633 | 0.141824 | 0.020803 | 0.037759 | 0.036478 | 0.075871 | -0.072040 | 0.072623 | 23.923 | No |
| rs11733751 | 4 | 11638235 | T/G | 0.079931 | 0.016853 | -0.117963 | 0.033518 | -0.029178 | 0.030769 | 0.007342 | 0.008874 | -0.016197 | 0.017646 | -0.004916 | 0.016169 | 22.494 | No |
| rs6891113 | 5 | 81393118 | G/A | 0.077170 | 0.016511 | -0.047109 | 0.032328 | -0.091698 | 0.029681 | 0.010841 | 0.008582 | -0.007061 | 0.017083 | -0.012801 | 0.015635 | 21.845 | No |
| rs319589 | 5 | 134255333 | A/G | -0.072554 | 0.015604 | 0.058382 | 0.031063 | 0.093508 | 0.029639 | 0.015272 | 0.008321 | -0.027441 | 0.016590 | -0.000912 | 0.015527 | 21.620 | No |
| rs55848061 | 7 | 3454639 | A/T | 0.095239 | 0.016353 | -0.115224 | 0.031723 | -0.039593 | 0.029507 | -0.017421 | 0.008541 | 0.011532 | 0.017080 | 0.020823 | 0.015822 | 33.918 | Yes |
| rs72703427 | 9 | 21494476 | T/C | -0.168677 | 0.035815 | 0.202594 | 0.072124 | 0.134101 | 0.068088 | 0.020840 | 0.019107 | 0.006260 | 0.038344 | -0.034335 | 0.036212 | 22.181 | No |
| rs75056252 | 18 | 65712339 | G/A | 0.216029 | 0.046772 | -0.269735 | 0.094080 | -0.168027 | 0.086904 | 0.046607 | 0.024900 | 0.023466 | 0.048177 | -0.108356 | 0.045543 | 21.333 | No |

**Table S152:** Cognitive performance → Hourly income (10 SNPs, 1 at the stricter selection threshold)

| | | | | Exposure | | | | | | Outcome | | | | | | | |
|---|---|---|---|---|---|---|---|---|---|---|---|---|---|---|---|---|---|
| SNP | Chr | Position (bp) | EA/OA | $\hat{\gamma}_o$ | SE | $\hat{\gamma}_f$ | SE | $\hat{\gamma}_m$ | SE | $\hat{\beta}_o$ | SE | $\hat{\beta}_f$ | SE | $\hat{\beta}_m$ | SE | $F$ | Strict |
| rs13432716 | 2 | 42167674 | C/T | -0.122979 | 0.026915 | 0.162526 | 0.052268 | 0.064386 | 0.048598 | -0.028617 | 0.020858 | 0.043867 | 0.038047 | 0.009432 | 0.034859 | 20.877 | No |
| rs10211399 | 2 | 105970891 | T/G | -0.112528 | 0.023826 | 0.163807 | 0.046258 | 0.054630 | 0.044379 | 0.027207 | 0.018384 | -0.021292 | 0.034151 | -0.018028 | 0.031866 | 22.306 | No |
| rs1975554 | 2 | 223540299 | C/T | 0.094808 | 0.020633 | -0.072727 | 0.040609 | -0.098797 | 0.037652 | 0.019989 | 0.015667 | -0.031191 | 0.028996 | -0.007576 | 0.025996 | 21.114 | No |
| rs4676797 | 3 | 120261365 | A/T | 0.361144 | 0.073837 | -0.493583 | 0.147820 | -0.217633 | 0.141824 | 0.081969 | 0.055144 | -0.089058 | 0.103586 | -0.052042 | 0.097280 | 23.923 | No |
| rs11733751 | 4 | 11638235 | T/G | 0.079931 | 0.016853 | -0.117963 | 0.033518 | -0.029178 | 0.030769 | 0.013514 | 0.013088 | -0.025845 | 0.024177 | -0.007647 | 0.021627 | 22.494 | No |
| rs6891113 | 5 | 81393118 | G/A | 0.077170 | 0.016511 | -0.047109 | 0.032328 | -0.091698 | 0.029681 | 0.003074 | 0.012671 | -0.013007 | 0.023343 | 0.013288 | 0.020845 | 21.845 | No |
| rs319589 | 5 | 134255333 | A/G | -0.072554 | 0.015604 | 0.058382 | 0.031063 | 0.093508 | 0.029639 | -0.017144 | 0.012044 | 0.002055 | 0.022446 | 0.016611 | 0.020719 | 21.620 | No |
| rs55848061 | 7 | 3454639 | A/T | 0.095239 | 0.016353 | -0.115224 | 0.031723 | -0.039593 | 0.029507 | 0.017913 | 0.012651 | -0.025614 | 0.023451 | 0.006675 | 0.021121 | 33.918 | Yes |
| rs72703427 | 9 | 21494476 | T/C | -0.168677 | 0.035815 | 0.202594 | 0.072124 | 0.134101 | 0.068088 | -0.027088 | 0.027606 | 0.009066 | 0.051256 | 0.017504 | 0.047656 | 22.181 | No |
| rs75056252 | 18 | 65712339 | G/A | 0.216029 | 0.046772 | -0.269735 | 0.094080 | -0.168027 | 0.086904 | 0.070942 | 0.036355 | -0.004255 | 0.065816 | -0.130963 | 0.060753 | 21.333 | No |

**Table S153:** Cognitive performance → Household income (10 SNPs, 1 at the stricter selection threshold)

| | | | | Exposure | | | | | | Outcome | | | | | | | |
|---|---|---|---|---|---|---|---|---|---|---|---|---|---|---|---|---|---|
| SNP | Chr | Position (bp) | EA/OA | $\hat{\gamma}_o$ | SE | $\hat{\gamma}_f$ | SE | $\hat{\gamma}_m$ | SE | $\hat{\beta}_o$ | SE | $\hat{\beta}_f$ | SE | $\hat{\beta}_m$ | SE | $F$ | Strict |
| rs13432716 | 2 | 42167674 | C/T | -0.122979 | 0.026915 | 0.162526 | 0.052268 | 0.064386 | 0.048598 | 0.012605 | 0.017001 | 0.013053 | 0.033273 | -0.035734 | 0.030736 | 20.877 | No |
| rs10211399 | 2 | 105970891 | T/G | -0.112528 | 0.023826 | 0.163807 | 0.046258 | 0.054630 | 0.044379 | 0.020627 | 0.014959 | -0.003497 | 0.029470 | -0.027963 | 0.027758 | 22.306 | No |
| rs1975554 | 2 | 223540299 | C/T | 0.094808 | 0.020633 | -0.072727 | 0.040609 | -0.098797 | 0.037652 | 0.013220 | 0.012803 | -0.018376 | 0.025355 | 0.001957 | 0.023125 | 21.114 | No |
| rs4676797 | 3 | 120261365 | A/T | 0.361144 | 0.073837 | -0.493583 | 0.147820 | -0.217633 | 0.141824 | 0.025078 | 0.044918 | 0.046364 | 0.090567 | -0.104507 | 0.085321 | 23.923 | No |
| rs11733751 | 4 | 11638235 | T/G | 0.079931 | 0.016853 | -0.117963 | 0.033518 | -0.029178 | 0.030769 | 0.003577 | 0.010633 | 0.008764 | 0.020975 | -0.026548 | 0.019032 | 22.494 | No |
| rs6891113 | 5 | 81393118 | G/A | 0.077170 | 0.016511 | -0.047109 | 0.032328 | -0.091698 | 0.029681 | -0.008530 | 0.010272 | -0.015504 | 0.020293 | 0.032413 | 0.018386 | 21.845 | No |
| rs319589 | 5 | 134255333 | A/G | -0.072554 | 0.015604 | 0.058382 | 0.031063 | 0.093508 | 0.029639 | -0.011420 | 0.009815 | 0.025298 | 0.019599 | 0.000644 | 0.018223 | 21.620 | No |
| rs55848061 | 7 | 3454639 | A/T | 0.095239 | 0.016353 | -0.115224 | 0.031723 | -0.039593 | 0.029507 | 0.012430 | 0.010275 | -0.036444 | 0.020382 | 0.018218 | 0.018654 | 33.918 | Yes |
| rs72703427 | 9 | 21494476 | T/C | -0.168677 | 0.035815 | 0.202594 | 0.072124 | 0.134101 | 0.068088 | -0.004472 | 0.022551 | 0.005971 | 0.045125 | -0.003026 | 0.042175 | 22.181 | No |
| rs75056252 | 18 | 65712339 | G/A | 0.216029 | 0.046772 | -0.269735 | 0.094080 | -0.168027 | 0.086904 | 0.092012 | 0.029388 | -0.066042 | 0.056888 | -0.138915 | 0.053424 | 21.333 | No |

**Table S154:** Cognitive performance → Migraine (10 SNPs, 1 at the stricter selection threshold)

| | | | | Exposure | | | | | | Outcome | | | | | | | |
|---|---|---|---|---|---|---|---|---|---|---|---|---|---|---|---|---|---|
| SNP | Chr | Position (bp) | EA/OA | $\hat{\gamma}_o$ | SE | $\hat{\gamma}_f$ | SE | $\hat{\gamma}_m$ | SE | $\hat{\beta}_o$ | SE | $\hat{\beta}_f$ | SE | $\hat{\beta}_m$ | SE | $F$ | Strict |
| rs13432716 | 2 | 42167674 | C/T | -0.122979 | 0.026915 | 0.162526 | 0.052268 | 0.064386 | 0.048598 | -0.011180 | 0.005572 | 0.016082 | 0.010979 | 0.010462 | 0.010191 | 20.877 | No |
| rs10211399 | 2 | 105970891 | T/G | -0.112528 | 0.023826 | 0.163807 | 0.046258 | 0.054630 | 0.044379 | -0.005316 | 0.004894 | 0.006747 | 0.009825 | 0.004585 | 0.009223 | 22.306 | No |
| rs1975554 | 2 | 223540299 | C/T | 0.094808 | 0.020633 | -0.072727 | 0.040609 | -0.098797 | 0.037652 | -0.001916 | 0.004185 | -0.003005 | 0.008396 | 0.007651 | 0.007676 | 21.114 | No |
| rs4676797 | 3 | 120261365 | A/T | 0.361144 | 0.073837 | -0.493583 | 0.147820 | -0.217633 | 0.141824 | 0.004969 | 0.014625 | -0.007055 | 0.029675 | -0.007023 | 0.028507 | 23.923 | No |
| rs11733751 | 4 | 11638235 | T/G | 0.079931 | 0.016853 | -0.117963 | 0.033518 | -0.029178 | 0.030769 | -0.001571 | 0.003492 | 0.004166 | 0.006972 | -0.002204 | 0.006342 | 22.494 | No |
| rs6891113 | 5 | 81393118 | G/A | 0.077170 | 0.016511 | -0.047109 | 0.032328 | -0.091698 | 0.029681 | 0.002562 | 0.003375 | 0.004068 | 0.006748 | -0.008015 | 0.006114 | 21.845 | No |
| rs319589 | 5 | 134255333 | A/G | -0.072554 | 0.015604 | 0.058382 | 0.031063 | 0.093508 | 0.029639 | -0.006592 | 0.003193 | 0.003138 | 0.006435 | 0.008068 | 0.006010 | 21.620 | No |
| rs55848061 | 7 | 3454639 | A/T | 0.095239 | 0.016353 | -0.115224 | 0.031723 | -0.039593 | 0.029507 | -0.005322 | 0.003375 | 0.005199 | 0.006786 | 0.005830 | 0.006206 | 33.918 | Yes |
| rs72703427 | 9 | 21494476 | T/C | -0.168677 | 0.035815 | 0.202594 | 0.072124 | 0.134101 | 0.068088 | 0.000658 | 0.007323 | -0.001140 | 0.014877 | 0.001957 | 0.013889 | 22.181 | No |
| rs75056252 | 18 | 65712339 | G/A | 0.216029 | 0.046772 | -0.269735 | 0.094080 | -0.168027 | 0.086904 | 0.007413 | 0.009593 | 0.001456 | 0.018734 | -0.014285 | 0.017589 | 21.333 | No |

**Table S155:** Cognitive performance → Morningness (10 SNPs, 1 at the stricter selection threshold)

| | | | | Exposure | | | | | | Outcome | | | | | | | |
|---|---|---|---|---|---|---|---|---|---|---|---|---|---|---|---|---|---|
| SNP | Chr | Position (bp) | EA/OA | $\hat{\gamma}_o$ | SE | $\hat{\gamma}_f$ | SE | $\hat{\gamma}_m$ | SE | $\hat{\beta}_o$ | SE | $\hat{\beta}_f$ | SE | $\hat{\beta}_m$ | SE | $F$ | Strict |
| rs13432716 | 2 | 42167674 | C/T | -0.122979 | 0.026915 | 0.162526 | 0.052268 | 0.064386 | 0.048598 | 0.004748 | 0.017487 | -0.026390 | 0.034657 | 0.022928 | 0.032203 | 20.877 | No |
| rs10211399 | 2 | 105970891 | T/G | -0.112528 | 0.023826 | 0.163807 | 0.046258 | 0.054630 | 0.044379 | -0.001062 | 0.015379 | 0.030687 | 0.030990 | -0.027786 | 0.029149 | 22.306 | No |
| rs1975554 | 2 | 223540299 | C/T | 0.094808 | 0.020633 | -0.072727 | 0.040609 | -0.098797 | 0.037652 | -0.002254 | 0.013158 | -0.014067 | 0.026425 | 0.022475 | 0.024155 | 21.114 | No |
| rs4676797 | 3 | 120261365 | A/T | 0.361144 | 0.073837 | -0.493583 | 0.147820 | -0.217633 | 0.141824 | -0.032700 | 0.045773 | -0.009563 | 0.093484 | 0.099549 | 0.088692 | 23.923 | No |
| rs11733751 | 4 | 11638235 | T/G | 0.079931 | 0.016853 | -0.117963 | 0.033518 | -0.029178 | 0.030769 | -0.007970 | 0.010956 | 0.011585 | 0.021895 | -0.007013 | 0.019896 | 22.494 | No |
| rs6891113 | 5 | 81393118 | G/A | 0.077170 | 0.016511 | -0.047109 | 0.032328 | -0.091698 | 0.029681 | -0.003474 | 0.010576 | -0.018435 | 0.021213 | 0.016264 | 0.019240 | 21.845 | No |
| rs319589 | 5 | 134255333 | A/G | -0.072554 | 0.015604 | 0.058382 | 0.031063 | 0.093508 | 0.029639 | -0.016757 | 0.010047 | 0.017010 | 0.020362 | 0.018561 | 0.019001 | 21.620 | No |
| rs55848061 | 7 | 3454639 | A/T | 0.095239 | 0.016353 | -0.115224 | 0.031723 | -0.039593 | 0.029507 | -0.013018 | 0.010589 | 0.024230 | 0.021296 | -0.010614 | 0.019471 | 33.918 | Yes |
| rs72703427 | 9 | 21494476 | T/C | -0.168677 | 0.035815 | 0.202594 | 0.072124 | 0.134101 | 0.068088 | 0.013659 | 0.023195 | -0.045821 | 0.047073 | 0.041833 | 0.044126 | 22.181 | No |
| rs75056252 | 18 | 65712339 | G/A | 0.216029 | 0.046772 | -0.269735 | 0.094080 | -0.168027 | 0.086904 | 0.005365 | 0.030118 | 0.061498 | 0.059164 | -0.053996 | 0.055639 | 21.333 | No |

**Table S156:** Cognitive performance → Myopia (10 SNPs, 1 at the stricter selection threshold)

| | | | | Exposure | | | | | | Outcome | | | | | | | |
|---|---|---|---|---|---|---|---|---|---|---|---|---|---|---|---|---|---|
| SNP | Chr | Position (bp) | EA/OA | $\hat{\gamma}_o$ | SE | $\hat{\gamma}_f$ | SE | $\hat{\gamma}_m$ | SE | $\hat{\beta}_o$ | SE | $\hat{\beta}_f$ | SE | $\hat{\beta}_m$ | SE | $F$ | Strict |
| rs13432716 | 2 | 42167674 | C/T | -0.122979 | 0.026915 | 0.162526 | 0.052268 | 0.064386 | 0.048598 | -0.027037 | 0.013125 | 0.019007 | 0.022582 | 0.024187 | 0.020591 | 20.877 | No |
| rs10211399 | 2 | 105970891 | T/G | -0.112528 | 0.023826 | 0.163807 | 0.046258 | 0.054630 | 0.044379 | -0.014603 | 0.011475 | 0.010082 | 0.020021 | 0.015284 | 0.018677 | 22.306 | No |
| rs1975554 | 2 | 223540299 | C/T | 0.094808 | 0.020633 | -0.072727 | 0.040609 | -0.098797 | 0.037652 | -0.019771 | 0.009781 | 0.030273 | 0.017220 | 0.010319 | 0.015525 | 21.114 | No |
| rs4676797 | 3 | 120261365 | A/T | 0.361144 | 0.073837 | -0.493583 | 0.147820 | -0.217633 | 0.141824 | -0.014810 | 0.033329 | -0.009666 | 0.060980 | -0.000715 | 0.057523 | 23.923 | No |
| rs11733751 | 4 | 11638235 | T/G | 0.079931 | 0.016853 | -0.117963 | 0.033518 | -0.029178 | 0.030769 | 0.012368 | 0.008100 | -0.017250 | 0.014391 | -0.006668 | 0.012847 | 22.494 | No |
| rs6891113 | 5 | 81393118 | G/A | 0.077170 | 0.016511 | -0.047109 | 0.032328 | -0.091698 | 0.029681 | -0.010247 | 0.007922 | 0.011421 | 0.014020 | 0.007978 | 0.012399 | 21.845 | No |
| rs319589 | 5 | 134255333 | A/G | -0.072554 | 0.015604 | 0.058382 | 0.031063 | 0.093508 | 0.029639 | 0.001218 | 0.007464 | 0.032156 | 0.013317 | -0.035071 | 0.012274 | 21.620 | No |
| rs55848061 | 7 | 3454639 | A/T | 0.095239 | 0.016353 | -0.115224 | 0.031723 | -0.039593 | 0.029507 | -0.000628 | 0.007846 | -0.015060 | 0.013693 | 0.012112 | 0.012332 | 33.918 | Yes |
| rs72703427 | 9 | 21494476 | T/C | -0.168677 | 0.035815 | 0.202594 | 0.072124 | 0.134101 | 0.068088 | 0.026347 | 0.016963 | -0.040926 | 0.030260 | -0.007437 | 0.028323 | 22.181 | No |
| rs75056252 | 18 | 65712339 | G/A | 0.216029 | 0.046772 | -0.269735 | 0.094080 | -0.168027 | 0.086904 | -0.045236 | 0.022382 | -0.022038 | 0.038799 | 0.117354 | 0.035933 | 21.333 | No |

**Table S157:** Cognitive performance → Neuroticism (10 SNPs, 1 at the stricter selection threshold)

| | | | | Exposure | | | | | | Outcome | | | | | | | |
|---|---|---|---|---|---|---|---|---|---|---|---|---|---|---|---|---|---|
| SNP | Chr | Position (bp) | EA/OA | $\hat{\gamma}_o$ | SE | $\hat{\gamma}_f$ | SE | $\hat{\gamma}_m$ | SE | $\hat{\beta}_o$ | SE | $\hat{\beta}_f$ | SE | $\hat{\beta}_m$ | SE | $F$ | Strict |
| rs13432716 | 2 | 42167674 | C/T | -0.122979 | 0.026915 | 0.162526 | 0.052268 | 0.064386 | 0.048598 | -0.012487 | 0.019183 | 0.050225 | 0.037755 | -0.021269 | 0.034823 | 20.877 | No |
| rs10211399 | 2 | 105970891 | T/G | -0.112528 | 0.023826 | 0.163807 | 0.046258 | 0.054630 | 0.044379 | 0.008756 | 0.016937 | 0.011123 | 0.033547 | -0.023714 | 0.031466 | 22.306 | No |
| rs1975554 | 2 | 223540299 | C/T | 0.094808 | 0.020633 | -0.072727 | 0.040609 | -0.098797 | 0.037652 | 0.011129 | 0.014497 | -0.013908 | 0.028996 | -0.004982 | 0.026396 | 21.114 | No |
| rs4676797 | 3 | 120261365 | A/T | 0.361144 | 0.073837 | -0.493583 | 0.147820 | -0.217633 | 0.141824 | -0.072856 | 0.050312 | 0.213246 | 0.100352 | -0.063267 | 0.095298 | 23.923 | No |
| rs11733751 | 4 | 11638235 | T/G | 0.079931 | 0.016853 | -0.117963 | 0.033518 | -0.029178 | 0.030769 | 0.013461 | 0.012115 | -0.031031 | 0.023963 | 0.002336 | 0.021653 | 22.494 | No |
| rs6891113 | 5 | 81393118 | G/A | 0.077170 | 0.016511 | -0.047109 | 0.032328 | -0.091698 | 0.029681 | 0.008395 | 0.011651 | 0.007173 | 0.023174 | -0.020415 | 0.020943 | 21.845 | No |
| rs319589 | 5 | 134255333 | A/G | -0.072554 | 0.015604 | 0.058382 | 0.031063 | 0.093508 | 0.029639 | -0.008256 | 0.011077 | 0.024004 | 0.022147 | -0.001914 | 0.020669 | 21.620 | No |
| rs55848061 | 7 | 3454639 | A/T | 0.095239 | 0.016353 | -0.115224 | 0.031723 | -0.039593 | 0.029507 | -0.007716 | 0.011661 | -0.014884 | 0.023205 | 0.022436 | 0.021180 | 33.918 | Yes |
| rs72703427 | 9 | 21494476 | T/C | -0.168677 | 0.035815 | 0.202594 | 0.072124 | 0.134101 | 0.068088 | 0.019294 | 0.025381 | 0.042962 | 0.051123 | -0.072364 | 0.047741 | 22.181 | No |
| rs75056252 | 18 | 65712339 | G/A | 0.216029 | 0.046772 | -0.269735 | 0.094080 | -0.168027 | 0.086904 | 0.021867 | 0.033301 | -0.120166 | 0.064457 | 0.083074 | 0.060388 | 21.333 | No |

**Table S158:** Cognitive performance $\rightarrow$ Non-HDL cholesterol (10 SNPs, 1 at the stricter selection threshold)

| | | | | Exposure | | | | | | Outcome | | | | | | | |
|---|---|---|---|---|---|---|---|---|---|---|---|---|---|---|---|---|---|
| SNP | Chr | Position (bp) | EA/OA | $\hat{\gamma}_o$ | SE | $\hat{\gamma}_f$ | SE | $\hat{\gamma}_m$ | SE | $\hat{\beta}_o$ | SE | $\hat{\beta}_f$ | SE | $\hat{\beta}_m$ | SE | $F$ | Strict |
| rs13432716 | 2 | 42167674 | C/T | -0.122979 | 0.026915 | 0.162526 | 0.052268 | 0.064386 | 0.048598 | -0.026817 | 0.017694 | 0.025098 | 0.035101 | 0.035297 | 0.032699 | 20.877 | No |
| rs10211399 | 2 | 105970891 | T/G | -0.112528 | 0.023826 | 0.163807 | 0.046258 | 0.054630 | 0.044379 | -0.012200 | 0.015501 | -0.033134 | 0.031500 | 0.055428 | 0.029714 | 22.306 | No |
| rs1975554 | 2 | 223540299 | C/T | 0.094808 | 0.020633 | -0.072727 | 0.040609 | -0.098797 | 0.037652 | -0.003398 | 0.013276 | 0.022432 | 0.026804 | -0.018053 | 0.024619 | 21.114 | No |
| rs4676797 | 3 | 120261365 | A/T | 0.361144 | 0.073837 | -0.493583 | 0.147820 | -0.217633 | 0.141824 | -0.016970 | 0.046149 | 0.061542 | 0.095014 | -0.002624 | 0.090544 | 23.923 | No |
| rs11733751 | 4 | 11638235 | T/G | 0.079931 | 0.016853 | -0.117963 | 0.033518 | -0.029178 | 0.030769 | 0.000353 | 0.011024 | -0.008378 | 0.022202 | -0.001737 | 0.020217 | 22.494 | No |
| rs6891113 | 5 | 81393118 | G/A | 0.077170 | 0.016511 | -0.047109 | 0.032328 | -0.091698 | 0.029681 | 0.011389 | 0.010640 | -0.018667 | 0.021465 | -0.007929 | 0.019496 | 21.845 | No |
| rs319589 | 5 | 134255333 | A/G | -0.072554 | 0.015604 | 0.058382 | 0.031063 | 0.093508 | 0.029639 | -0.000063 | 0.010171 | 0.007192 | 0.020699 | -0.003607 | 0.019347 | 21.620 | No |
| rs55848061 | 7 | 3454639 | A/T | 0.095239 | 0.016353 | -0.115224 | 0.031723 | -0.039593 | 0.029507 | 0.001809 | 0.010652 | -0.009778 | 0.021653 | 0.003467 | 0.019832 | 33.918 | Yes |
| rs72703427 | 9 | 21494476 | T/C | -0.168677 | 0.035815 | 0.202594 | 0.072124 | 0.134101 | 0.068088 | 0.019974 | 0.023444 | -0.014694 | 0.047946 | -0.013274 | 0.045394 | 22.181 | No |
| rs75056252 | 18 | 65712339 | G/A | 0.216029 | 0.046772 | -0.269735 | 0.094080 | -0.168027 | 0.086904 | 0.024359 | 0.030298 | 0.031483 | 0.060086 | -0.087162 | 0.056672 | 21.333 | No |

**Table S159:** Cognitive performance $\rightarrow$ Number of children (10 SNPs, 1 at the stricter selection threshold)

| | | | | Exposure | | | | | | Outcome | | | | | | | |
|---|---|---|---|---|---|---|---|---|---|---|---|---|---|---|---|---|---|
| SNP | Chr | Position (bp) | EA/OA | $\hat{\gamma}_o$ | SE | $\hat{\gamma}_f$ | SE | $\hat{\gamma}_m$ | SE | $\hat{\beta}_o$ | SE | $\hat{\beta}_f$ | SE | $\hat{\beta}_m$ | SE | $F$ | Strict |
| rs13432716 | 2 | 42167674 | C/T | -0.122979 | 0.026915 | 0.162526 | 0.052268 | 0.064386 | 0.048598 | -0.023618 | 0.017321 | 0.015736 | 0.034338 | 0.043377 | 0.031917 | 20.877 | No |
| rs10211399 | 2 | 105970891 | T/G | -0.112528 | 0.023826 | 0.163807 | 0.046258 | 0.054630 | 0.044379 | 0.013601 | 0.015229 | -0.022682 | 0.030712 | -0.003841 | 0.028892 | 22.306 | No |
| rs1975554 | 2 | 223540299 | C/T | 0.094808 | 0.020633 | -0.072727 | 0.040609 | -0.098797 | 0.037652 | 0.006739 | 0.013024 | -0.013701 | 0.026188 | 0.007433 | 0.023933 | 21.114 | No |
| rs4676797 | 3 | 120261365 | A/T | 0.361144 | 0.073837 | -0.493583 | 0.147820 | -0.217633 | 0.141824 | -0.023643 | 0.045282 | 0.097476 | 0.092582 | -0.097247 | 0.087837 | 23.923 | No |
| rs11733751 | 4 | 11638235 | T/G | 0.079931 | 0.016853 | -0.117963 | 0.033518 | -0.029178 | 0.030769 | 0.002201 | 0.010847 | 0.007704 | 0.021687 | -0.017674 | 0.019707 | 22.494 | No |
| rs6891113 | 5 | 81393118 | G/A | 0.077170 | 0.016511 | -0.047109 | 0.032328 | -0.091698 | 0.029681 | -0.014460 | 0.010469 | 0.031430 | 0.021026 | -0.014627 | 0.019071 | 21.845 | No |
| rs319589 | 5 | 134255333 | A/G | -0.072554 | 0.015604 | 0.058382 | 0.031063 | 0.093508 | 0.029639 | 0.025422 | 0.009944 | -0.022485 | 0.020170 | -0.026358 | 0.018826 | 21.620 | No |
| rs55848061 | 7 | 3454639 | A/T | 0.095239 | 0.016353 | -0.115224 | 0.031723 | -0.039593 | 0.029507 | 0.000659 | 0.010483 | 0.015341 | 0.021111 | -0.026271 | 0.019305 | 33.918 | Yes |
| rs72703427 | 9 | 21494476 | T/C | -0.168677 | 0.035815 | 0.202594 | 0.072124 | 0.134101 | 0.068088 | 0.011274 | 0.022986 | 0.025486 | 0.046655 | -0.030532 | 0.043761 | 22.181 | No |
| rs75056252 | 18 | 65712339 | G/A | 0.216029 | 0.046772 | -0.269735 | 0.094080 | -0.168027 | 0.086904 | -0.006370 | 0.029875 | -0.014846 | 0.058657 | 0.005237 | 0.055220 | 21.333 | No |

**Table S160:** Cognitive performance $\rightarrow$ Self-rated health (10 SNPs, 1 at the stricter selection threshold)

| | | | | Exposure | | | | | | Outcome | | | | | | | |
|---|---|---|---|---|---|---|---|---|---|---|---|---|---|---|---|---|---|
| SNP | Chr | Position (bp) | EA/OA | $\hat{\gamma}_o$ | SE | $\hat{\gamma}_f$ | SE | $\hat{\gamma}_m$ | SE | $\hat{\beta}_o$ | SE | $\hat{\beta}_f$ | SE | $\hat{\beta}_m$ | SE | $F$ | Strict |
| rs13432716 | 2 | 42167674 | C/T | -0.122979 | 0.026915 | 0.162526 | 0.052268 | 0.064386 | 0.048598 | 0.029524 | 0.017408 | -0.024006 | 0.034470 | -0.034586 | 0.032033 | 20.877 | No |
| rs10211399 | 2 | 105970891 | T/G | -0.112528 | 0.023826 | 0.163807 | 0.046258 | 0.054630 | 0.044379 | 0.007387 | 0.015288 | -0.022829 | 0.030816 | -0.003012 | 0.028986 | 22.306 | No |
| rs1975554 | 2 | 223540299 | C/T | 0.094808 | 0.020633 | -0.072727 | 0.040609 | -0.098797 | 0.037652 | -0.008032 | 0.013068 | -0.003464 | 0.026260 | 0.032705 | 0.024018 | 21.114 | No |
| rs4676797 | 3 | 120261365 | A/T | 0.361144 | 0.073837 | -0.493583 | 0.147820 | -0.217633 | 0.141824 | 0.049005 | 0.045455 | 0.038925 | 0.092801 | -0.105453 | 0.088058 | 23.923 | No |
| rs11733751 | 4 | 11638235 | T/G | 0.079931 | 0.016853 | -0.117963 | 0.033518 | -0.029178 | 0.030769 | 0.004641 | 0.010879 | -0.017660 | 0.021753 | 0.007501 | 0.019774 | 22.494 | No |
| rs6891113 | 5 | 81393118 | G/A | 0.077170 | 0.016511 | -0.047109 | 0.032328 | -0.091698 | 0.029681 | -0.004587 | 0.010505 | 0.018806 | 0.021077 | 0.001611 | 0.019131 | 21.845 | No |
| rs319589 | 5 | 134255333 | A/G | -0.072554 | 0.015604 | 0.058382 | 0.031063 | 0.093508 | 0.029639 | 0.001815 | 0.009993 | 0.010602 | 0.020247 | -0.017868 | 0.018899 | 21.620 | No |
| rs55848061 | 7 | 3454639 | A/T | 0.095239 | 0.016353 | -0.115224 | 0.031723 | -0.039593 | 0.029507 | 0.013054 | 0.010512 | -0.028397 | 0.021159 | 0.010922 | 0.019363 | 33.918 | Yes |
| rs72703427 | 9 | 21494476 | T/C | -0.168677 | 0.035815 | 0.202594 | 0.072124 | 0.134101 | 0.068088 | -0.003835 | 0.023058 | -0.008273 | 0.046805 | 0.018701 | 0.043921 | 22.181 | No |
| rs75056252 | 18 | 65712339 | G/A | 0.216029 | 0.046772 | -0.269735 | 0.094080 | -0.168027 | 0.086904 | 0.044899 | 0.029992 | -0.062565 | 0.058811 | -0.017890 | 0.055305 | 21.333 | No |

**Table S161:** Cognitive performance $\rightarrow$ Subjective well-being (10 SNPs, 1 at the stricter selection threshold)

| | | | | Exposure | | | | | | Outcome | | | | | | | |
|---|---|---|---|---|---|---|---|---|---|---|---|---|---|---|---|---|---|
| SNP | Chr | Position (bp) | EA/OA | $\hat{\gamma}_o$ | SE | $\hat{\gamma}_f$ | SE | $\hat{\gamma}_m$ | SE | $\hat{\beta}_o$ | SE | $\hat{\beta}_f$ | SE | $\hat{\beta}_m$ | SE | $F$ | Strict |
| rs13432716 | 2 | 42167674 | C/T | -0.122979 | 0.026915 | 0.162526 | 0.052268 | 0.064386 | 0.048598 | 0.006037 | 0.027751 | -0.057901 | 0.053744 | 0.047762 | 0.050163 | 20.877 | No |
| rs10211399 | 2 | 105970891 | T/G | -0.112528 | 0.023826 | 0.163807 | 0.046258 | 0.054630 | 0.044379 | 0.004627 | 0.024647 | 0.022516 | 0.047862 | -0.044437 | 0.045884 | 22.306 | No |
| rs1975554 | 2 | 223540299 | C/T | 0.094808 | 0.020633 | -0.072727 | 0.040609 | -0.098797 | 0.037652 | 0.000329 | 0.021347 | 0.002249 | 0.042009 | -0.000453 | 0.038911 | 21.114 | No |
| rs4676797 | 3 | 120261365 | A/T | 0.361144 | 0.073837 | -0.493583 | 0.147820 | -0.217633 | 0.141824 | -0.054414 | 0.075509 | 0.092770 | 0.152812 | 0.004323 | 0.146753 | 23.923 | No |
| rs11733751 | 4 | 11638235 | T/G | 0.079931 | 0.016853 | -0.117963 | 0.033518 | -0.029178 | 0.030769 | -0.001868 | 0.017516 | 0.014950 | 0.034720 | -0.024043 | 0.031856 | 22.494 | No |
| rs6891113 | 5 | 81393118 | G/A | 0.077170 | 0.016511 | -0.047109 | 0.032328 | -0.091698 | 0.029681 | 0.009741 | 0.017090 | 0.003341 | 0.033452 | -0.015773 | 0.030694 | 21.845 | No |
| rs319589 | 5 | 134255333 | A/G | -0.072554 | 0.015604 | 0.058382 | 0.031063 | 0.093508 | 0.029639 | -0.001062 | 0.016054 | 0.008045 | 0.031986 | -0.015355 | 0.030543 | 21.620 | No |
| rs55848061 | 7 | 3454639 | A/T | 0.095239 | 0.016353 | -0.115224 | 0.031723 | -0.039593 | 0.029507 | -0.012862 | 0.016978 | 0.028294 | 0.032915 | -0.006037 | 0.030556 | 33.918 | Yes |
| rs72703427 | 9 | 21494476 | T/C | -0.168677 | 0.035815 | 0.202594 | 0.072124 | 0.134101 | 0.068088 | -0.025663 | 0.037222 | -0.028566 | 0.074750 | 0.095866 | 0.070550 | 22.181 | No |
| rs75056252 | 18 | 65712339 | G/A | 0.216029 | 0.046772 | -0.269735 | 0.094080 | -0.168027 | 0.086904 | -0.009981 | 0.048246 | -0.011095 | 0.097098 | 0.009469 | 0.089612 | 21.333 | No |

**Table S162:** Cognitive performance $\rightarrow$ Systolic blood pressure (10 SNPs, 1 at the stricter selection threshold)

| | | | | Exposure | | | | | | Outcome | | | | | | | |
|---|---|---|---|---|---|---|---|---|---|---|---|---|---|---|---|---|---|
| SNP | Chr | Position (bp) | EA/OA | $\hat{\gamma}_o$ | SE | $\hat{\gamma}_f$ | SE | $\hat{\gamma}_m$ | SE | $\hat{\beta}_o$ | SE | $\hat{\beta}_f$ | SE | $\hat{\beta}_m$ | SE | $F$ | Strict |
| rs13432716 | 2 | 42167674 | C/T | -0.122979 | 0.026915 | 0.162526 | 0.052268 | 0.064386 | 0.048598 | -0.001438 | 0.017441 | -0.006445 | 0.034715 | 0.003954 | 0.032287 | 20.877 | No |
| rs10211399 | 2 | 105970891 | T/G | -0.112528 | 0.023826 | 0.163807 | 0.046258 | 0.054630 | 0.044379 | -0.010396 | 0.015258 | 0.009771 | 0.030973 | 0.009879 | 0.029163 | 22.306 | No |
| rs1975554 | 2 | 223540299 | C/T | 0.094808 | 0.020633 | -0.072727 | 0.040609 | -0.098797 | 0.037652 | 0.014977 | 0.013044 | -0.009426 | 0.026353 | -0.019223 | 0.024135 | 21.114 | No |
| rs4676797 | 3 | 120261365 | A/T | 0.361144 | 0.073837 | -0.493583 | 0.147820 | -0.217633 | 0.141824 | 0.063473 | 0.045390 | -0.092533 | 0.093708 | -0.013420 | 0.089408 | 23.923 | No |
| rs11733751 | 4 | 11638235 | T/G | 0.079931 | 0.016853 | -0.117963 | 0.033518 | -0.029178 | 0.030769 | -0.011969 | 0.010839 | 0.036734 | 0.021843 | -0.010324 | 0.019889 | 22.494 | No |
| rs6891113 | 5 | 81393118 | G/A | 0.077170 | 0.016511 | -0.047109 | 0.032328 | -0.091698 | 0.029681 | 0.021685 | 0.010484 | -0.035687 | 0.021172 | -0.010357 | 0.019243 | 21.845 | No |
| rs319589 | 5 | 134255333 | A/G | -0.072554 | 0.015604 | 0.058382 | 0.031063 | 0.093508 | 0.029639 | -0.015962 | 0.010001 | 0.019652 | 0.020358 | 0.009495 | 0.019022 | 21.620 | No |
| rs55848061 | 7 | 3454639 | A/T | 0.095239 | 0.016353 | -0.115224 | 0.031723 | -0.039593 | 0.029507 | -0.013769 | 0.010478 | 0.036596 | 0.021257 | -0.011441 | 0.019475 | 33.918 | Yes |
| rs72703427 | 9 | 21494476 | T/C | -0.168677 | 0.035815 | 0.202594 | 0.072124 | 0.134101 | 0.068088 | -0.006739 | 0.023067 | -0.009486 | 0.047208 | 0.024664 | 0.044358 | 22.181 | No |
| rs75056252 | 18 | 65712339 | G/A | 0.216029 | 0.046772 | -0.269735 | 0.094080 | -0.168027 | 0.086904 | 0.011161 | 0.030012 | 0.007981 | 0.059371 | -0.019603 | 0.055803 | 21.333 | No |

### Depressive symptoms

**Table S163:** Depressive symptoms → Age at first birth (9 SNPs, 1 at the stricter selection threshold)

| | | | | Exposure | | | | | | Outcome | | | | | | | |
|---|---|---|---|---|---|---|---|---|---|---|---|---|---|---|---|---|---|
| SNP | Chr | Position (bp) | EA/OA | $\hat{\gamma}_o$ | SE | $\hat{\gamma}_f$ | SE | $\hat{\gamma}_m$ | SE | $\hat{\beta}_o$ | SE | $\hat{\beta}_f$ | SE | $\hat{\beta}_m$ | SE | $F$ | Strict |
| rs13403104 | 2 | 216766522 | C/A | -0.165789 | 0.034849 | 0.121943 | 0.070183 | 0.177405 | 0.066254 | -0.070987 | 0.050522 | 0.112351 | 0.105110 | 0.045466 | 0.099547 | 22.632 | No |
| rs11718931 | 3 | 61105630 | T/C | -0.054136 | 0.010976 | 0.021555 | 0.021702 | 0.077158 | 0.019669 | 0.005345 | 0.016224 | -0.072710 | 0.033833 | 0.066079 | 0.030670 | 24.327 | No |
| rs9680883 | 3 | 172262961 | A/G | 0.077945 | 0.016423 | -0.054269 | 0.033664 | -0.086794 | 0.031258 | -0.018129 | 0.024638 | 0.040079 | 0.052696 | 0.006063 | 0.048186 | 22.525 | No |
| rs13115879 | 4 | 108841562 | T/G | -0.130454 | 0.028347 | 0.180318 | 0.056541 | 0.051698 | 0.050997 | 0.075379 | 0.041726 | -0.269884 | 0.084857 | 0.114330 | 0.077792 | 21.179 | No |
| rs333005 | 4 | 172869817 | A/T | -0.061346 | 0.011069 | 0.077344 | 0.021981 | 0.032854 | 0.019856 | 0.023299 | 0.016273 | -0.037407 | 0.034142 | 0.013065 | 0.030639 | 30.715 | Yes |
| rs1060242 | 8 | 67380528 | C/T | -0.049340 | 0.010280 | 0.061287 | 0.020833 | 0.030662 | 0.019289 | 0.003012 | 0.015173 | -0.010313 | 0.032512 | 0.010892 | 0.030105 | 23.036 | No |
| rs11065126 | 12 | 120880707 | A/G | -0.144430 | 0.030950 | 0.152728 | 0.064953 | 0.099403 | 0.061167 | -0.002314 | 0.045310 | -0.163360 | 0.095094 | 0.163902 | 0.088580 | 21.777 | No |
| rs9512739 | 13 | 28102482 | T/G | -0.054443 | 0.011154 | 0.042998 | 0.022705 | 0.060108 | 0.021279 | -0.001809 | 0.016646 | 0.015041 | 0.035575 | -0.006545 | 0.033041 | 23.824 | No |
| rs8071579 | 17 | 3845656 | A/G | 0.052033 | 0.011020 | -0.045770 | 0.022115 | -0.056498 | 0.020018 | -0.009235 | 0.016561 | -0.037051 | 0.034438 | 0.055859 | 0.031052 | 22.294 | No |

**Table S164:** Depressive symptoms → Age at menarche (9 SNPs, 1 at the stricter selection threshold)

| | | | | Exposure | | | | | | Outcome | | | | | | | |
|---|---|---|---|---|---|---|---|---|---|---|---|---|---|---|---|---|---|
| SNP | Chr | Position (bp) | EA/OA | $\hat{\gamma}_o$ | SE | $\hat{\gamma}_f$ | SE | $\hat{\gamma}_m$ | SE | $\hat{\beta}_o$ | SE | $\hat{\beta}_f$ | SE | $\hat{\beta}_m$ | SE | $F$ | Strict |
| rs13403104 | 2 | 216766522 | C/A | -0.165789 | 0.034849 | 0.121943 | 0.070183 | 0.177405 | 0.066254 | 0.078124 | 0.043116 | -0.147757 | 0.085820 | -0.006533 | 0.080629 | 22.632 | No |
| rs11718931 | 3 | 61105630 | T/C | -0.054136 | 0.010976 | 0.021555 | 0.021702 | 0.077158 | 0.019669 | 0.007722 | 0.013975 | -0.007834 | 0.027581 | -0.015530 | 0.024807 | 24.327 | No |
| rs9680883 | 3 | 172262961 | A/G | 0.077945 | 0.016423 | -0.054269 | 0.033664 | -0.086794 | 0.031258 | -0.015756 | 0.021040 | 0.014988 | 0.043137 | 0.023721 | 0.039234 | 22.525 | No |
| rs13115879 | 4 | 108841562 | T/G | -0.130454 | 0.028347 | 0.180318 | 0.056541 | 0.051698 | 0.050997 | -0.039287 | 0.036162 | 0.124143 | 0.072661 | -0.054703 | 0.064999 | 21.179 | No |
| rs333005 | 4 | 172869817 | A/T | -0.061346 | 0.011069 | 0.077344 | 0.021981 | 0.032854 | 0.019856 | -0.014862 | 0.013993 | 0.035632 | 0.028034 | -0.010476 | 0.025062 | 30.715 | Yes |
| rs1060242 | 8 | 67380528 | C/T | -0.049340 | 0.010280 | 0.061287 | 0.020833 | 0.030662 | 0.019289 | -0.003668 | 0.013027 | 0.033978 | 0.026630 | -0.025277 | 0.024494 | 23.036 | No |
| rs11065126 | 12 | 120880707 | A/G | -0.144430 | 0.030950 | 0.152728 | 0.064953 | 0.099403 | 0.061167 | -0.001131 | 0.038925 | -0.043027 | 0.078553 | 0.036326 | 0.073449 | 21.777 | No |
| rs9512739 | 13 | 28102482 | T/G | -0.054443 | 0.011154 | 0.042998 | 0.022705 | 0.060108 | 0.021279 | 0.012969 | 0.014244 | -0.017260 | 0.028762 | 0.012966 | 0.026655 | 23.824 | No |
| rs8071579 | 17 | 3845656 | A/G | 0.052033 | 0.011020 | -0.045770 | 0.022115 | -0.056498 | 0.020018 | 0.009451 | 0.014092 | -0.027567 | 0.028142 | 0.010279 | 0.025294 | 22.294 | No |

**Table S165:** Depressive symptoms → Asthma (9 SNPs, 1 at the stricter selection threshold)

| | | | | Exposure | | | | | | Outcome | | | | | | | |
|---|---|---|---|---|---|---|---|---|---|---|---|---|---|---|---|---|---|
| SNP | Chr | Position (bp) | EA/OA | $\hat{\gamma}_o$ | SE | $\hat{\gamma}_f$ | SE | $\hat{\gamma}_m$ | SE | $\hat{\beta}_o$ | SE | $\hat{\beta}_f$ | SE | $\hat{\beta}_m$ | SE | $F$ | Strict |
| rs13403104 | 2 | 216766522 | C/A | -0.165789 | 0.034849 | 0.121943 | 0.070183 | 0.177405 | 0.066254 | -0.011437 | 0.012516 | 0.032348 | 0.025305 | -0.009761 | 0.023730 | 22.632 | No |
| rs11718931 | 3 | 61105630 | T/C | -0.054136 | 0.010976 | 0.021555 | 0.021702 | 0.077158 | 0.019669 | 0.005759 | 0.003944 | -0.008488 | 0.007822 | 0.000992 | 0.007098 | 24.327 | No |
| rs9680883 | 3 | 172262961 | A/G | 0.077945 | 0.016423 | -0.054269 | 0.033664 | -0.086794 | 0.031258 | -0.003917 | 0.005919 | 0.005649 | 0.012138 | -0.001729 | 0.011296 | 22.525 | No |
| rs13115879 | 4 | 108841562 | T/G | -0.130454 | 0.028347 | 0.180318 | 0.056541 | 0.051698 | 0.050997 | -0.003059 | 0.010202 | 0.022031 | 0.020251 | -0.010642 | 0.018457 | 21.179 | No |
| rs333005 | 4 | 172869817 | A/T | -0.061346 | 0.011069 | 0.077344 | 0.021981 | 0.032854 | 0.019856 | -0.006810 | 0.003980 | 0.002658 | 0.007912 | 0.010227 | 0.007151 | 30.715 | Yes |
| rs1060242 | 8 | 67380528 | C/T | -0.049340 | 0.010280 | 0.061287 | 0.020833 | 0.030662 | 0.019289 | 0.000380 | 0.003695 | -0.002908 | 0.007490 | 0.002673 | 0.006928 | 23.036 | No |
| rs11065126 | 12 | 120880707 | A/G | -0.144430 | 0.030950 | 0.152728 | 0.064953 | 0.099403 | 0.061167 | -0.004047 | 0.011109 | 0.028717 | 0.023378 | -0.027132 | 0.022027 | 21.777 | No |
| rs9512739 | 13 | 28102482 | T/G | -0.054443 | 0.011154 | 0.042998 | 0.022705 | 0.060108 | 0.021279 | -0.003808 | 0.004015 | 0.012936 | 0.008146 | -0.003868 | 0.007641 | 23.824 | No |
| rs8071579 | 17 | 3845656 | A/G | 0.052033 | 0.011020 | -0.045770 | 0.022115 | -0.056498 | 0.020018 | 0.001080 | 0.003967 | -0.000839 | 0.007973 | -0.001309 | 0.007236 | 22.294 | No |

**Table S166:** Depressive symptoms → BMI (9 SNPs, 1 at the stricter selection threshold)

| | | | | Exposure | | | | | | Outcome | | | | | | | |
|---|---|---|---|---|---|---|---|---|---|---|---|---|---|---|---|---|---|
| SNP | Chr | Position (bp) | EA/OA | $\hat{\gamma}_o$ | SE | $\hat{\gamma}_f$ | SE | $\hat{\gamma}_m$ | SE | $\hat{\beta}_o$ | SE | $\hat{\beta}_f$ | SE | $\hat{\beta}_m$ | SE | $F$ | Strict |
| rs13403104 | 2 | 216766522 | C/A | -0.165789 | 0.034849 | 0.121943 | 0.070183 | 0.177405 | 0.066254 | -0.018552 | 0.032491 | 0.062881 | 0.066026 | -0.027478 | 0.061894 | 22.632 | No |
| rs11718931 | 3 | 61105630 | T/C | -0.054136 | 0.010976 | 0.021555 | 0.021702 | 0.077158 | 0.019669 | 0.008967 | 0.010131 | 0.003038 | 0.020323 | -0.004707 | 0.018514 | 24.327 | No |
| rs9680883 | 3 | 172262961 | A/G | 0.077945 | 0.016423 | -0.054269 | 0.033664 | -0.086794 | 0.031258 | 0.016360 | 0.015346 | 0.020354 | 0.031676 | -0.054396 | 0.029529 | 22.525 | No |
| rs13115879 | 4 | 108841562 | T/G | -0.130454 | 0.028347 | 0.180318 | 0.056541 | 0.051698 | 0.050997 | 0.003533 | 0.026455 | -0.058781 | 0.052859 | 0.051776 | 0.048157 | 21.179 | No |
| rs333005 | 4 | 172869817 | A/T | -0.061346 | 0.011069 | 0.077344 | 0.021981 | 0.032854 | 0.019856 | 0.004061 | 0.010249 | -0.025874 | 0.020606 | 0.013160 | 0.018680 | 30.715 | Yes |
| rs1060242 | 8 | 67380528 | C/T | -0.049340 | 0.010280 | 0.061287 | 0.020833 | 0.030662 | 0.019289 | -0.005780 | 0.009602 | 0.025060 | 0.019578 | -0.029164 | 0.018140 | 23.036 | No |
| rs11065126 | 12 | 120880707 | A/G | -0.144430 | 0.030950 | 0.152728 | 0.064953 | 0.099403 | 0.061167 | 0.045229 | 0.028837 | -0.073528 | 0.061320 | -0.078160 | 0.057791 | 21.777 | No |
| rs9512739 | 13 | 28102482 | T/G | -0.054443 | 0.011154 | 0.042998 | 0.022705 | 0.060108 | 0.021279 | -0.033371 | 0.010439 | 0.013456 | 0.021327 | 0.024896 | 0.020042 | 23.824 | No |
| rs8071579 | 17 | 3845656 | A/G | 0.052033 | 0.011020 | -0.045770 | 0.022115 | -0.056498 | 0.020018 | 0.001237 | 0.010174 | -0.010262 | 0.020724 | 0.005745 | 0.018859 | 22.294 | No |

**Table S167:** Depressive symptoms → Cigarettes per day (9 SNPs, 1 at the stricter selection threshold)

| | | | | Exposure | | | | | | Outcome | | | | | | | |
|---|---|---|---|---|---|---|---|---|---|---|---|---|---|---|---|---|---|
| SNP | Chr | Position (bp) | EA/OA | $\hat{\gamma}_o$ | SE | $\hat{\gamma}_f$ | SE | $\hat{\gamma}_m$ | SE | $\hat{\beta}_o$ | SE | $\hat{\beta}_f$ | SE | $\hat{\beta}_m$ | SE | $F$ | Strict |
| rs13403104 | 2 | 216766522 | C/A | -0.165789 | 0.034849 | 0.121943 | 0.070183 | 0.177405 | 0.066254 | 0.000415 | 0.059730 | 0.017468 | 0.122012 | -0.043838 | 0.115207 | 22.632 | No |
| rs11718931 | 3 | 61105630 | T/C | -0.054136 | 0.010976 | 0.021555 | 0.021702 | 0.077158 | 0.019669 | -0.003857 | 0.018917 | 0.067313 | 0.040293 | -0.064130 | 0.036907 | 24.327 | No |
| rs9680883 | 3 | 172262961 | A/G | 0.077945 | 0.016423 | -0.054269 | 0.033664 | -0.086794 | 0.031258 | -0.028964 | 0.028585 | 0.044556 | 0.062419 | 0.007235 | 0.058374 | 22.525 | No |
| rs13115879 | 4 | 108841562 | T/G | -0.130454 | 0.028347 | 0.180318 | 0.056541 | 0.051698 | 0.050997 | -0.043752 | 0.049627 | 0.079820 | 0.103734 | 0.024339 | 0.092354 | 21.179 | No |
| rs333005 | 4 | 172869817 | A/T | -0.061346 | 0.011069 | 0.077344 | 0.021981 | 0.032854 | 0.019856 | -0.026456 | 0.019526 | 0.008825 | 0.040747 | 0.046323 | 0.036864 | 30.715 | Yes |
| rs1060242 | 8 | 67380528 | C/T | -0.049340 | 0.010280 | 0.061287 | 0.020833 | 0.030662 | 0.019289 | 0.013062 | 0.017838 | 0.008216 | 0.039292 | -0.042219 | 0.036657 | 23.036 | No |
| rs11065126 | 12 | 120880707 | A/G | -0.144430 | 0.030950 | 0.152728 | 0.064953 | 0.099403 | 0.061167 | 0.034965 | 0.052403 | -0.059347 | 0.122563 | -0.063967 | 0.116961 | 21.777 | No |
| rs9512739 | 13 | 28102482 | T/G | -0.054443 | 0.011154 | 0.042998 | 0.022705 | 0.060108 | 0.021279 | 0.000181 | 0.019398 | -0.017828 | 0.040919 | 0.004647 | 0.038370 | 23.824 | No |
| rs8071579 | 17 | 3845656 | A/G | 0.052033 | 0.011020 | -0.045770 | 0.022115 | -0.056498 | 0.020018 | -0.030313 | 0.019222 | 0.039015 | 0.040310 | 0.010028 | 0.036725 | 22.294 | No |

**Table S168:** Depressive symptoms → Cognitive performance (9 SNPs, 1 at the stricter selection threshold)

| | | | | Exposure | | | | | | Outcome | | | | | | | |
|---|---|---|---|---|---|---|---|---|---|---|---|---|---|---|---|---|---|
| SNP | Chr | Position (bp) | EA/OA | $\hat{\gamma}_o$ | SE | $\hat{\gamma}_f$ | SE | $\hat{\gamma}_m$ | SE | $\hat{\beta}_o$ | SE | $\hat{\beta}_f$ | SE | $\hat{\beta}_m$ | SE | $F$ | Strict |
| rs13403104 | 2 | 216766522 | C/A | -0.165789 | 0.034849 | 0.121943 | 0.070183 | 0.177405 | 0.066254 | -0.045087 | 0.052072 | 0.091360 | 0.097675 | 0.006780 | 0.092292 | 22.632 | No |
| rs11718931 | 3 | 61105630 | T/C | -0.054136 | 0.010976 | 0.021555 | 0.021702 | 0.077158 | 0.019669 | 0.019729 | 0.016346 | 0.008663 | 0.031879 | -0.029402 | 0.029329 | 24.327 | No |
| rs9680883 | 3 | 172262961 | A/G | 0.077945 | 0.016423 | -0.054269 | 0.033664 | -0.086794 | 0.031258 | 0.024853 | 0.024688 | -0.030694 | 0.049744 | 0.004846 | 0.047260 | 22.525 | No |
| rs13115879 | 4 | 108841562 | T/G | -0.130454 | 0.028347 | 0.180318 | 0.056541 | 0.051698 | 0.050997 | 0.052110 | 0.043046 | -0.207480 | 0.083307 | 0.082049 | 0.075845 | 21.179 | No |
| rs333005 | 4 | 172869817 | A/T | -0.061346 | 0.011069 | 0.077344 | 0.021981 | 0.032854 | 0.019856 | 0.003289 | 0.016600 | 0.020408 | 0.032858 | -0.033522 | 0.029818 | 30.715 | Yes |
| rs1060242 | 8 | 67380528 | C/T | -0.049340 | 0.010280 | 0.061287 | 0.020833 | 0.030662 | 0.019289 | 0.016029 | 0.015406 | 0.014130 | 0.030354 | -0.052911 | 0.028388 | 23.036 | No |
| rs11065126 | 12 | 120880707 | A/G | -0.144430 | 0.030950 | 0.152728 | 0.064953 | 0.099403 | 0.061167 | 0.038411 | 0.045893 | -0.107668 | 0.096593 | 0.074413 | 0.092632 | 21.777 | No |
| rs9512739 | 13 | 28102482 | T/G | -0.054443 | 0.011154 | 0.042998 | 0.022705 | 0.060108 | 0.021279 | -0.018733 | 0.016746 | 0.071468 | 0.034228 | -0.037987 | 0.032219 | 23.824 | No |
| rs8071579 | 17 | 3845656 | A/G | 0.052033 | 0.011020 | -0.045770 | 0.022115 | -0.056498 | 0.020018 | -0.032157 | 0.016506 | 0.000402 | 0.033092 | 0.059140 | 0.030542 | 22.294 | No |

**Table S169:** Depressive symptoms → Diastolic blood pressure (9 SNPs, 1 at the stricter selection threshold)

| | | | | Exposure | | | | | | Outcome | | | | | | | |
|---|---|---|---|---|---|---|---|---|---|---|---|---|---|---|---|---|---|
| SNP | Chr | Position (bp) | EA/OA | $\hat{\gamma}_o$ | SE | $\hat{\gamma}_f$ | SE | $\hat{\gamma}_m$ | SE | $\hat{\beta}_o$ | SE | $\hat{\beta}_f$ | SE | $\hat{\beta}_m$ | SE | $F$ | Strict |
| rs13403104 | 2 | 216766522 | C/A | -0.165789 | 0.034849 | 0.121943 | 0.070183 | 0.177405 | 0.066254 | -0.013995 | 0.033586 | 0.038451 | 0.068476 | -0.005007 | 0.064210 | 22.632 | No |
| rs11718931 | 3 | 61105630 | T/C | -0.054136 | 0.010976 | 0.021555 | 0.021702 | 0.077158 | 0.019669 | 0.003008 | 0.010505 | -0.008449 | 0.021127 | 0.008011 | 0.019234 | 24.327 | No |
| rs9680883 | 3 | 172262961 | A/G | 0.077945 | 0.016423 | -0.054269 | 0.033664 | -0.086794 | 0.031258 | -0.006531 | 0.015839 | -0.015759 | 0.032840 | 0.031199 | 0.030609 | 22.525 | No |
| rs13115879 | 4 | 108841562 | T/G | -0.130454 | 0.028347 | 0.180318 | 0.056541 | 0.051698 | 0.050997 | -0.018952 | 0.027319 | 0.106061 | 0.054832 | -0.057090 | 0.050146 | 21.179 | No |
| rs333005 | 4 | 172869817 | A/T | -0.061346 | 0.011069 | 0.077344 | 0.021981 | 0.032854 | 0.019856 | 0.016236 | 0.010616 | -0.023180 | 0.021383 | -0.007456 | 0.019386 | 30.715 | Yes |
| rs1060242 | 8 | 67380528 | C/T | -0.049340 | 0.010280 | 0.061287 | 0.020833 | 0.030662 | 0.019289 | 0.019607 | 0.009917 | -0.022800 | 0.020307 | -0.029985 | 0.018806 | 23.036 | No |
| rs11065126 | 12 | 120880707 | A/G | -0.144430 | 0.030950 | 0.152728 | 0.064953 | 0.099403 | 0.061167 | 0.055716 | 0.029724 | -0.015106 | 0.063242 | -0.075732 | 0.059665 | 21.777 | No |
| rs9512739 | 13 | 28102482 | T/G | -0.054443 | 0.011154 | 0.042998 | 0.022705 | 0.060108 | 0.021279 | 0.003868 | 0.010782 | 0.005942 | 0.022091 | -0.014528 | 0.020743 | 23.824 | No |
| rs8071579 | 17 | 3845656 | A/G | 0.052033 | 0.011020 | -0.045770 | 0.022115 | -0.056498 | 0.020018 | 0.010221 | 0.010564 | -0.009829 | 0.021545 | -0.007185 | 0.019607 | 22.294 | No |

**Table S170:** Depressive symptoms → Drinks per week (9 SNPs, 1 at the stricter selection threshold)

| | | | | Exposure | | | | | | Outcome | | | | | | | |
|---|---|---|---|---|---|---|---|---|---|---|---|---|---|---|---|---|---|
| SNP | Chr | Position (bp) | EA/OA | $\hat{\gamma}_o$ | SE | $\hat{\gamma}_f$ | SE | $\hat{\gamma}_m$ | SE | $\hat{\beta}_o$ | SE | $\hat{\beta}_f$ | SE | $\hat{\beta}_m$ | SE | $F$ | Strict |
| rs13403104 | 2 | 216766522 | C/A | -0.165789 | 0.034849 | 0.121943 | 0.070183 | 0.177405 | 0.066254 | 0.068126 | 0.057151 | 0.057582 | 0.118710 | -0.148445 | 0.114526 | 22.632 | No |
| rs11718931 | 3 | 61105630 | T/C | -0.054136 | 0.010976 | 0.021555 | 0.021702 | 0.077158 | 0.019669 | -0.021010 | 0.018699 | 0.011624 | 0.036744 | 0.023998 | 0.033407 | 24.327 | No |
| rs9680883 | 3 | 172262961 | A/G | 0.077945 | 0.016423 | -0.054269 | 0.033664 | -0.086794 | 0.031258 | 0.019547 | 0.027604 | 0.011317 | 0.057392 | -0.057379 | 0.054132 | 22.525 | No |
| rs13115879 | 4 | 108841562 | T/G | -0.130454 | 0.028347 | 0.180318 | 0.056541 | 0.051698 | 0.050997 | 0.048304 | 0.048372 | -0.162765 | 0.098684 | 0.054155 | 0.086051 | 21.179 | No |
| rs333005 | 4 | 172869817 | A/T | -0.061346 | 0.011069 | 0.077344 | 0.021981 | 0.032854 | 0.019856 | 0.029630 | 0.018514 | -0.055155 | 0.036930 | 0.010711 | 0.033666 | 30.715 | Yes |
| rs1060242 | 8 | 67380528 | C/T | -0.049340 | 0.010280 | 0.061287 | 0.020833 | 0.030662 | 0.019289 | -0.028399 | 0.017530 | 0.058336 | 0.035401 | -0.013838 | 0.032857 | 23.036 | No |
| rs11065126 | 12 | 120880707 | A/G | -0.144430 | 0.030950 | 0.152728 | 0.064953 | 0.099403 | 0.061167 | 0.033469 | 0.051554 | -0.030096 | 0.110155 | -0.016792 | 0.103368 | 21.777 | No |
| rs9512739 | 13 | 28102482 | T/G | -0.054443 | 0.011154 | 0.042998 | 0.022705 | 0.060108 | 0.021279 | 0.017776 | 0.019068 | 0.011032 | 0.038988 | -0.040264 | 0.036122 | 23.824 | No |
| rs8071579 | 17 | 3845656 | A/G | 0.052033 | 0.011020 | -0.045770 | 0.022115 | -0.056498 | 0.020018 | 0.015113 | 0.018767 | -0.051055 | 0.037436 | 0.015770 | 0.033797 | 22.294 | No |

**Table S171:** Depressive symptoms → Eczema (9 SNPs, 1 at the stricter selection threshold)

| | | | | Exposure | | | | | | Outcome | | | | | | | |
|---|---|---|---|---|---|---|---|---|---|---|---|---|---|---|---|---|---|
| SNP | Chr | Position (bp) | EA/OA | $\hat{\gamma}_o$ | SE | $\hat{\gamma}_f$ | SE | $\hat{\gamma}_m$ | SE | $\hat{\beta}_o$ | SE | $\hat{\beta}_f$ | SE | $\hat{\beta}_m$ | SE | $F$ | Strict |
| rs13403104 | 2 | 216766522 | C/A | -0.165789 | 0.034849 | 0.121943 | 0.070183 | 0.177405 | 0.066254 | -0.014366 | 0.006200 | 0.041904 | 0.012565 | -0.013014 | 0.011695 | 22.632 | No |
| rs11718931 | 3 | 61105630 | T/C | -0.054136 | 0.010976 | 0.021555 | 0.021702 | 0.077158 | 0.019669 | 0.002014 | 0.001964 | -0.001944 | 0.003886 | -0.002071 | 0.003518 | 24.327 | No |
| rs9680883 | 3 | 172262961 | A/G | 0.077945 | 0.016423 | -0.054269 | 0.033664 | -0.086794 | 0.031258 | -0.002633 | 0.002930 | 0.001061 | 0.006023 | 0.004633 | 0.005598 | 22.525 | No |
| rs13115879 | 4 | 108841562 | T/G | -0.130454 | 0.028347 | 0.180318 | 0.056541 | 0.051698 | 0.050997 | -0.003472 | 0.005065 | 0.002087 | 0.009979 | 0.003267 | 0.009055 | 21.179 | No |
| rs333005 | 4 | 172869817 | A/T | -0.061346 | 0.011069 | 0.077344 | 0.021981 | 0.032854 | 0.019856 | 0.003022 | 0.001978 | 0.000360 | 0.003913 | -0.005139 | 0.003526 | 30.715 | Yes |
| rs1060242 | 8 | 67380528 | C/T | -0.049340 | 0.010280 | 0.061287 | 0.020833 | 0.030662 | 0.019289 | -0.002025 | 0.001832 | 0.000565 | 0.003717 | 0.002219 | 0.003440 | 23.036 | No |
| rs11065126 | 12 | 120880707 | A/G | -0.144430 | 0.030950 | 0.152728 | 0.064953 | 0.099403 | 0.061167 | 0.003597 | 0.005539 | 0.008353 | 0.011610 | -0.015300 | 0.010893 | 21.777 | No |
| rs9512739 | 13 | 28102482 | T/G | -0.054443 | 0.011154 | 0.042998 | 0.022705 | 0.060108 | 0.021279 | -0.001047 | 0.001991 | -0.001573 | 0.004041 | 0.003726 | 0.003785 | 23.824 | No |
| rs8071579 | 17 | 3845656 | A/G | 0.052033 | 0.011020 | -0.045770 | 0.022115 | -0.056498 | 0.020018 | -0.001865 | 0.001975 | -0.003945 | 0.003971 | 0.007768 | 0.003592 | 22.294 | No |

**Table S172:** Depressive symptoms → Educational attainment (9 SNPs, 1 at the stricter selection threshold)

| | | | | Exposure | | | | | | Outcome | | | | | | | |
|---|---|---|---|---|---|---|---|---|---|---|---|---|---|---|---|---|---|
| SNP | Chr | Position (bp) | EA/OA | $\hat{\gamma}_o$ | SE | $\hat{\gamma}_f$ | SE | $\hat{\gamma}_m$ | SE | $\hat{\beta}_o$ | SE | $\hat{\beta}_f$ | SE | $\hat{\beta}_m$ | SE | $F$ | Strict |
| rs13403104 | 2 | 216766522 | C/A | -0.165789 | 0.034849 | 0.121943 | 0.070183 | 0.177405 | 0.066254 | -0.025532 | 0.030890 | -0.063218 | 0.062135 | 0.125428 | 0.058244 | 22.632 | No |
| rs11718931 | 3 | 61105630 | T/C | -0.054136 | 0.010976 | 0.021555 | 0.021702 | 0.077158 | 0.019669 | 0.007039 | 0.009546 | -0.028162 | 0.019007 | 0.007669 | 0.017378 | 24.327 | No |
| rs9680883 | 3 | 172262961 | A/G | 0.077945 | 0.016423 | -0.054269 | 0.033664 | -0.086794 | 0.031258 | 0.039348 | 0.014508 | -0.055561 | 0.029719 | -0.012132 | 0.027730 | 22.525 | No |
| rs13115879 | 4 | 108841562 | T/G | -0.130454 | 0.028347 | 0.180318 | 0.056541 | 0.051698 | 0.050997 | 0.034448 | 0.025103 | -0.064172 | 0.049585 | -0.011075 | 0.045310 | 21.179 | No |
| rs333005 | 4 | 172869817 | A/T | -0.061346 | 0.011069 | 0.077344 | 0.021981 | 0.032854 | 0.019856 | 0.010891 | 0.009664 | -0.025257 | 0.019281 | -0.002219 | 0.017529 | 30.715 | Yes |
| rs1060242 | 8 | 67380528 | C/T | -0.049340 | 0.010280 | 0.061287 | 0.020833 | 0.030662 | 0.019289 | 0.005391 | 0.009119 | -0.031541 | 0.018384 | 0.010991 | 0.017051 | 23.036 | No |
| rs11065126 | 12 | 120880707 | A/G | -0.144430 | 0.030950 | 0.152728 | 0.064953 | 0.099403 | 0.061167 | -0.011937 | 0.027312 | -0.061844 | 0.057395 | 0.101425 | 0.054251 | 21.777 | No |
| rs9512739 | 13 | 28102482 | T/G | -0.054443 | 0.011154 | 0.042998 | 0.022705 | 0.060108 | 0.021279 | -0.010471 | 0.009909 | 0.036264 | 0.020009 | -0.006812 | 0.018817 | 23.824 | No |
| rs8071579 | 17 | 3845656 | A/G | 0.052033 | 0.011020 | -0.045770 | 0.022115 | -0.056498 | 0.020018 | -0.014626 | 0.009581 | 0.017328 | 0.019358 | 0.006765 | 0.017685 | 22.294 | No |

**Table S173:** Depressive symptoms → Ever smoked (9 SNPs, 1 at the stricter selection threshold)

| | | | | Exposure | | | | | | Outcome | | | | | | | |
|---|---|---|---|---|---|---|---|---|---|---|---|---|---|---|---|---|---|
| SNP | Chr | Position (bp) | EA/OA | $\hat{\gamma}_o$ | SE | $\hat{\gamma}_f$ | SE | $\hat{\gamma}_m$ | SE | $\hat{\beta}_o$ | SE | $\hat{\beta}_f$ | SE | $\hat{\beta}_m$ | SE | $F$ | Strict |
| rs13403104 | 2 | 216766522 | C/A | -0.165789 | 0.034849 | 0.121943 | 0.070183 | 0.177405 | 0.066254 | -0.012544 | 0.016535 | -0.001049 | 0.033722 | 0.030304 | 0.031635 | 22.632 | No |
| rs11718931 | 3 | 61105630 | T/C | -0.054136 | 0.010976 | 0.021555 | 0.021702 | 0.077158 | 0.019669 | -0.007114 | 0.005177 | -0.001047 | 0.010400 | 0.018252 | 0.009455 | 24.327 | No |
| rs9680883 | 3 | 172262961 | A/G | 0.077945 | 0.016423 | -0.054269 | 0.033664 | -0.086794 | 0.031258 | 0.007510 | 0.007805 | -0.004907 | 0.016160 | -0.007444 | 0.015046 | 22.525 | No |
| rs13115879 | 4 | 108841562 | T/G | -0.130454 | 0.028347 | 0.180318 | 0.056541 | 0.051698 | 0.050997 | 0.001775 | 0.013453 | -0.007500 | 0.026961 | -0.004582 | 0.024559 | 21.179 | No |
| rs333005 | 4 | 172869817 | A/T | -0.061346 | 0.011069 | 0.077344 | 0.021981 | 0.032854 | 0.019856 | 0.001618 | 0.005232 | -0.008658 | 0.010527 | -0.002622 | 0.009527 | 30.715 | Yes |
| rs1060242 | 8 | 67380528 | C/T | -0.049340 | 0.010280 | 0.061287 | 0.020833 | 0.030662 | 0.019289 | 0.005141 | 0.004877 | 0.006961 | 0.009980 | -0.019270 | 0.009239 | 23.036 | No |
| rs11065126 | 12 | 120880707 | A/G | -0.144430 | 0.030950 | 0.152728 | 0.064953 | 0.099403 | 0.061167 | -0.018443 | 0.014623 | 0.007769 | 0.031177 | 0.019993 | 0.029390 | 21.777 | No |
| rs9512739 | 13 | 28102482 | T/G | -0.054443 | 0.011154 | 0.042998 | 0.022705 | 0.060108 | 0.021279 | -0.002617 | 0.005300 | -0.000098 | 0.010879 | 0.004898 | 0.010213 | 23.824 | No |
| rs8071579 | 17 | 3845656 | A/G | 0.052033 | 0.011020 | -0.045770 | 0.022115 | -0.056498 | 0.020018 | 0.007025 | 0.005200 | -0.017475 | 0.010604 | 0.006416 | 0.009631 | 22.294 | No |

**Table S174:** Depressive symptoms → Ever used cannabis (9 SNPs, 1 at the stricter selection threshold)

| | | | | Exposure | | | | | | Outcome | | | | | | | |
|---|---|---|---|---|---|---|---|---|---|---|---|---|---|---|---|---|---|
| SNP | Chr | Position (bp) | EA/OA | $\hat{\gamma}_o$ | SE | $\hat{\gamma}_f$ | SE | $\hat{\gamma}_m$ | SE | $\hat{\beta}_o$ | SE | $\hat{\beta}_f$ | SE | $\hat{\beta}_m$ | SE | $F$ | Strict |
| rs13403104 | 2 | 216766522 | C/A | -0.165789 | 0.034849 | 0.121943 | 0.070183 | 0.177405 | 0.066254 | 0.010881 | 0.022311 | 0.000990 | 0.046491 | -0.010108 | 0.044849 | 22.632 | No |
| rs11718931 | 3 | 61105630 | T/C | -0.054136 | 0.010976 | 0.021555 | 0.021702 | 0.077158 | 0.019669 | -0.010008 | 0.007289 | 0.005416 | 0.014375 | 0.016263 | 0.013084 | 24.327 | No |
| rs9680883 | 3 | 172262961 | A/G | 0.077945 | 0.016423 | -0.054269 | 0.033664 | -0.086794 | 0.031258 | 0.013519 | 0.010773 | -0.009112 | 0.022492 | -0.020438 | 0.021223 | 22.525 | No |
| rs13115879 | 4 | 108841562 | T/G | -0.130454 | 0.028347 | 0.180318 | 0.056541 | 0.051698 | 0.050997 | -0.008933 | 0.018873 | -0.063287 | 0.038627 | 0.074332 | 0.033795 | 21.179 | No |
| rs333005 | 4 | 172869817 | A/T | -0.061346 | 0.011069 | 0.077344 | 0.021981 | 0.032854 | 0.019856 | -0.001841 | 0.007213 | 0.010128 | 0.014444 | -0.006803 | 0.013178 | 30.715 | Yes |
| rs1060242 | 8 | 67380528 | C/T | -0.049340 | 0.010280 | 0.061287 | 0.020833 | 0.030662 | 0.019289 | -0.003349 | 0.006844 | -0.012956 | 0.013873 | 0.015390 | 0.012881 | 23.036 | No |
| rs11065126 | 12 | 120880707 | A/G | -0.144430 | 0.030950 | 0.152728 | 0.064953 | 0.099403 | 0.061167 | -0.003567 | 0.020102 | -0.056976 | 0.043110 | 0.073661 | 0.040463 | 21.777 | No |
| rs9512739 | 13 | 28102482 | T/G | -0.054443 | 0.011154 | 0.042998 | 0.022705 | 0.060108 | 0.021279 | -0.000098 | 0.007440 | 0.016747 | 0.015290 | -0.014312 | 0.014173 | 23.824 | No |
| rs8071579 | 17 | 3845656 | A/G | 0.052033 | 0.011020 | -0.045770 | 0.022115 | -0.056498 | 0.020018 | 0.000437 | 0.007311 | -0.015903 | 0.014648 | 0.009258 | 0.013235 | 22.294 | No |

**Table S175:** Depressive symptoms $\rightarrow$ $FEV_1$ (9 SNPs, 1 at the stricter selection threshold)

| | | | | Exposure | | | | | | Outcome | | | | | | | |
|---|---|---|---|---|---|---|---|---|---|---|---|---|---|---|---|---|---|
| SNP | Chr | Position (bp) | EA/OA | $\hat{\gamma}_o$ | SE | $\hat{\gamma}_f$ | SE | $\hat{\gamma}_m$ | SE | $\hat{\beta}_o$ | SE | $\hat{\beta}_f$ | SE | $\hat{\beta}_m$ | SE | $F$ | Strict |
| rs13403104 | 2 | 216766522 | C/A | -0.165789 | 0.034849 | 0.121943 | 0.070183 | 0.177405 | 0.066254 | 0.021080 | 0.031417 | -0.083016 | 0.062578 | 0.075153 | 0.058694 | 22.632 | No |
| rs11718931 | 3 | 61105630 | T/C | -0.054136 | 0.010976 | 0.021555 | 0.021702 | 0.077158 | 0.019669 | -0.007121 | 0.009776 | 0.032501 | 0.019468 | -0.017779 | 0.017688 | 24.327 | No |
| rs9680883 | 3 | 172262961 | A/G | 0.077945 | 0.016423 | -0.054269 | 0.033664 | -0.086794 | 0.031258 | 0.013661 | 0.014711 | -0.014166 | 0.030320 | -0.014863 | 0.028264 | 22.525 | No |
| rs13115879 | 4 | 108841562 | T/G | -0.130454 | 0.028347 | 0.180318 | 0.056541 | 0.051698 | 0.050997 | -0.001929 | 0.025388 | -0.003027 | 0.050078 | 0.011879 | 0.045561 | 21.179 | No |
| rs333005 | 4 | 172869817 | A/T | -0.061346 | 0.011069 | 0.077344 | 0.021981 | 0.032854 | 0.019856 | 0.006730 | 0.009862 | -0.010449 | 0.019683 | -0.002887 | 0.017798 | 30.715 | Yes |
| rs1060242 | 8 | 67380528 | C/T | -0.049340 | 0.010280 | 0.061287 | 0.020833 | 0.030662 | 0.019289 | -0.001924 | 0.009213 | 0.017447 | 0.018695 | -0.018428 | 0.017305 | 23.036 | No |
| rs11065126 | 12 | 120880707 | A/G | -0.144430 | 0.030950 | 0.152728 | 0.064953 | 0.099403 | 0.061167 | -0.014747 | 0.027568 | -0.043815 | 0.057808 | 0.126481 | 0.054492 | 21.777 | No |
| rs9512739 | 13 | 28102482 | T/G | -0.054443 | 0.011154 | 0.042998 | 0.022705 | 0.060108 | 0.021279 | 0.008577 | 0.010009 | -0.018342 | 0.020302 | 0.010545 | 0.019065 | 23.824 | No |
| rs8071579 | 17 | 3845656 | A/G | 0.052033 | 0.011020 | -0.045770 | 0.022115 | -0.056498 | 0.020018 | -0.014746 | 0.009825 | 0.008690 | 0.019829 | 0.022116 | 0.017977 | 22.294 | No |

**Table S176:** Depressive symptoms $\rightarrow$ Hay fever (9 SNPs, 1 at the stricter selection threshold)

| | | | | Exposure | | | | | | Outcome | | | | | | | |
|---|---|---|---|---|---|---|---|---|---|---|---|---|---|---|---|---|---|
| SNP | Chr | Position (bp) | EA/OA | $\hat{\gamma}_o$ | SE | $\hat{\gamma}_f$ | SE | $\hat{\gamma}_m$ | SE | $\hat{\beta}_o$ | SE | $\hat{\beta}_f$ | SE | $\hat{\beta}_m$ | SE | $F$ | Strict |
| rs13403104 | 2 | 216766522 | C/A | -0.165789 | 0.034849 | 0.121943 | 0.070183 | 0.177405 | 0.066254 | -0.027893 | 0.013654 | 0.033094 | 0.028505 | 0.028596 | 0.027036 | 22.632 | No |
| rs11718931 | 3 | 61105630 | T/C | -0.054136 | 0.010976 | 0.021555 | 0.021702 | 0.077158 | 0.019669 | 0.001228 | 0.004259 | 0.001830 | 0.008614 | -0.002231 | 0.007844 | 24.327 | No |
| rs9680883 | 3 | 172262961 | A/G | 0.077945 | 0.016423 | -0.054269 | 0.033664 | -0.086794 | 0.031258 | -0.009290 | 0.006408 | -0.005853 | 0.013378 | 0.023287 | 0.012490 | 22.525 | No |
| rs13115879 | 4 | 108841562 | T/G | -0.130454 | 0.028347 | 0.180318 | 0.056541 | 0.051698 | 0.050997 | 0.005023 | 0.011153 | -0.003538 | 0.022795 | -0.008061 | 0.020860 | 21.179 | No |
| rs333005 | 4 | 172869817 | A/T | -0.061346 | 0.011069 | 0.077344 | 0.021981 | 0.032854 | 0.019856 | -0.001411 | 0.004307 | -0.006353 | 0.008677 | 0.008218 | 0.007888 | 30.715 | Yes |
| rs1060242 | 8 | 67380528 | C/T | -0.049340 | 0.010280 | 0.061287 | 0.020833 | 0.030662 | 0.019289 | 0.000545 | 0.003986 | 0.008589 | 0.008316 | -0.007255 | 0.007747 | 23.036 | No |
| rs11065126 | 12 | 120880707 | A/G | -0.144430 | 0.030950 | 0.152728 | 0.064953 | 0.099403 | 0.061167 | 0.022497 | 0.012055 | 0.003543 | 0.026171 | -0.047400 | 0.024733 | 21.777 | No |
| rs9512739 | 13 | 28102482 | T/G | -0.054443 | 0.011154 | 0.042998 | 0.022705 | 0.060108 | 0.021279 | -0.006498 | 0.004341 | 0.024138 | 0.008982 | -0.010907 | 0.008470 | 23.824 | No |
| rs8071579 | 17 | 3845656 | A/G | 0.052033 | 0.011020 | -0.045770 | 0.022115 | -0.056498 | 0.020018 | 0.002713 | 0.004299 | -0.009982 | 0.008757 | 0.004052 | 0.007990 | 22.294 | No |

**Table S177:** Depressive symptoms $\rightarrow$ HDL cholesterol (9 SNPs, 1 at the stricter selection threshold)

| | | | | Exposure | | | | | | Outcome | | | | | | | |
|---|---|---|---|---|---|---|---|---|---|---|---|---|---|---|---|---|---|
| SNP | Chr | Position (bp) | EA/OA | $\hat{\gamma}_o$ | SE | $\hat{\gamma}_f$ | SE | $\hat{\gamma}_m$ | SE | $\hat{\beta}_o$ | SE | $\hat{\beta}_f$ | SE | $\hat{\beta}_m$ | SE | $F$ | Strict |
| rs13403104 | 2 | 216766522 | C/A | -0.165789 | 0.034849 | 0.121943 | 0.070183 | 0.177405 | 0.066254 | 0.076646 | 0.035433 | -0.104265 | 0.072675 | -0.002107 | 0.069409 | 22.632 | No |
| rs11718931 | 3 | 61105630 | T/C | -0.054136 | 0.010976 | 0.021555 | 0.021702 | 0.077158 | 0.019669 | -0.012525 | 0.011032 | -0.007692 | 0.022049 | 0.024424 | 0.020045 | 24.327 | No |
| rs9680883 | 3 | 172262961 | A/G | 0.077945 | 0.016423 | -0.054269 | 0.033664 | -0.086794 | 0.031258 | -0.035707 | 0.016625 | 0.032831 | 0.034329 | 0.009694 | 0.032104 | 22.525 | No |
| rs13115879 | 4 | 108841562 | T/G | -0.130454 | 0.028347 | 0.180318 | 0.056541 | 0.051698 | 0.050997 | 0.014735 | 0.028670 | 0.069580 | 0.057490 | -0.133088 | 0.052277 | 21.179 | No |
| rs333005 | 4 | 172869817 | A/T | -0.061346 | 0.011069 | 0.077344 | 0.021981 | 0.032854 | 0.019856 | 0.004299 | 0.011127 | 0.033372 | 0.022327 | -0.039269 | 0.020247 | 30.715 | Yes |
| rs1060242 | 8 | 67380528 | C/T | -0.049340 | 0.010280 | 0.061287 | 0.020833 | 0.030662 | 0.019289 | 0.011837 | 0.010397 | -0.035922 | 0.021339 | 0.022691 | 0.019801 | 23.036 | No |
| rs11065126 | 12 | 120880707 | A/G | -0.144430 | 0.030950 | 0.152728 | 0.064953 | 0.099403 | 0.061167 | -0.036461 | 0.031090 | 0.071408 | 0.066256 | 0.055661 | 0.062343 | 21.777 | No |
| rs9512739 | 13 | 28102482 | T/G | -0.054443 | 0.011154 | 0.042998 | 0.022705 | 0.060108 | 0.021279 | 0.010276 | 0.011330 | -0.001286 | 0.023049 | -0.010488 | 0.021633 | 23.824 | No |
| rs8071579 | 17 | 3845656 | A/G | 0.052033 | 0.011020 | -0.045770 | 0.022115 | -0.056498 | 0.020018 | -0.016325 | 0.011064 | 0.027183 | 0.022510 | 0.011293 | 0.020500 | 22.294 | No |

**Table S178:** Depressive symptoms → Height (9 SNPs, 1 at the stricter selection threshold)

| | | | | Exposure | | | | | | Outcome | | | | | | | |
|---|---|---|---|---|---|---|---|---|---|---|---|---|---|---|---|---|---|
| SNP | Chr | Position (bp) | EA/OA | $\hat{\gamma}_o$ | SE | $\hat{\gamma}_f$ | SE | $\hat{\gamma}_m$ | SE | $\hat{\beta}_o$ | SE | $\hat{\beta}_f$ | SE | $\hat{\beta}_m$ | SE | $F$ | Strict |
| rs13403104 | 2 | 216766522 | C/A | -0.165789 | 0.034849 | 0.121943 | 0.070183 | 0.177405 | 0.066254 | -0.021276 | 0.027920 | 0.067237 | 0.055366 | -0.013986 | 0.051978 | 22.632 | No |
| rs11718931 | 3 | 61105630 | T/C | -0.054136 | 0.010976 | 0.021555 | 0.021702 | 0.077158 | 0.019669 | -0.016121 | 0.008578 | 0.005854 | 0.016937 | 0.032659 | 0.015534 | 24.327 | No |
| rs9680883 | 3 | 172262961 | A/G | 0.077945 | 0.016423 | -0.054269 | 0.033664 | -0.086794 | 0.031258 | 0.002042 | 0.013123 | -0.001822 | 0.026561 | 0.018012 | 0.024822 | 22.525 | No |
| rs13115879 | 4 | 108841562 | T/G | -0.130454 | 0.028347 | 0.180318 | 0.056541 | 0.051698 | 0.050997 | 0.018068 | 0.022716 | 0.021890 | 0.044404 | -0.080564 | 0.040416 | 21.179 | No |
| rs333005 | 4 | 172869817 | A/T | -0.061346 | 0.011069 | 0.077344 | 0.021981 | 0.032854 | 0.019856 | 0.010194 | 0.008698 | 0.001319 | 0.017207 | -0.023877 | 0.015694 | 30.715 | Yes |
| rs1060242 | 8 | 67380528 | C/T | -0.049340 | 0.010280 | 0.061287 | 0.020833 | 0.030662 | 0.019289 | -0.005344 | 0.008249 | 0.021040 | 0.016441 | -0.016386 | 0.015288 | 23.036 | No |
| rs11065126 | 12 | 120880707 | A/G | -0.144430 | 0.030950 | 0.152728 | 0.064953 | 0.099403 | 0.061167 | -0.035645 | 0.024724 | 0.056932 | 0.051571 | -0.102117 | 0.048764 | 21.777 | No |
| rs9512739 | 13 | 28102482 | T/G | -0.054443 | 0.011154 | 0.042998 | 0.022705 | 0.060108 | 0.021279 | 0.005188 | 0.008961 | -0.006850 | 0.017918 | -0.002961 | 0.016897 | 23.824 | No |
| rs8071579 | 17 | 3845656 | A/G | 0.052033 | 0.011020 | -0.045770 | 0.022115 | -0.056498 | 0.020018 | 0.009189 | 0.008592 | -0.035983 | 0.017248 | 0.015346 | 0.015796 | 22.294 | No |

**Table S179:** Depressive symptoms → Hourly income (9 SNPs, 1 at the stricter selection threshold)

| | | | | Exposure | | | | | | Outcome | | | | | | | |
|---|---|---|---|---|---|---|---|---|---|---|---|---|---|---|---|---|---|
| SNP | Chr | Position (bp) | EA/OA | $\hat{\gamma}_o$ | SE | $\hat{\gamma}_f$ | SE | $\hat{\gamma}_m$ | SE | $\hat{\beta}_o$ | SE | $\hat{\beta}_f$ | SE | $\hat{\beta}_m$ | SE | $F$ | Strict |
| rs13403104 | 2 | 216766522 | C/A | -0.165789 | 0.034849 | 0.121943 | 0.070183 | 0.177405 | 0.066254 | -0.045731 | 0.040854 | 0.035356 | 0.075471 | 0.102540 | 0.070451 | 22.632 | No |
| rs11718931 | 3 | 61105630 | T/C | -0.054136 | 0.010976 | 0.021555 | 0.021702 | 0.077158 | 0.019669 | 0.004994 | 0.012659 | -0.028499 | 0.023317 | 0.012069 | 0.020832 | 24.327 | No |
| rs9680883 | 3 | 172262961 | A/G | 0.077945 | 0.016423 | -0.054269 | 0.033664 | -0.086794 | 0.031258 | 0.006793 | 0.019097 | -0.028088 | 0.035819 | 0.028818 | 0.033039 | 22.525 | No |
| rs13115879 | 4 | 108841562 | T/G | -0.130454 | 0.028347 | 0.180318 | 0.056541 | 0.051698 | 0.050997 | 0.021251 | 0.032905 | -0.025081 | 0.060637 | 0.012439 | 0.054447 | 21.179 | No |
| rs333005 | 4 | 172869817 | A/T | -0.061346 | 0.011069 | 0.077344 | 0.021981 | 0.032854 | 0.019856 | 0.007712 | 0.012769 | -0.038425 | 0.023606 | 0.023787 | 0.021037 | 30.715 | Yes |
| rs1060242 | 8 | 67380528 | C/T | -0.049340 | 0.010280 | 0.061287 | 0.020833 | 0.030662 | 0.019289 | 0.014898 | 0.011990 | -0.053047 | 0.022247 | 0.016888 | 0.020311 | 23.036 | No |
| rs11065126 | 12 | 120880707 | A/G | -0.144430 | 0.030950 | 0.152728 | 0.064953 | 0.099403 | 0.061167 | 0.022572 | 0.035961 | -0.129083 | 0.068736 | 0.068969 | 0.063947 | 21.777 | No |
| rs9512739 | 13 | 28102482 | T/G | -0.054443 | 0.011154 | 0.042998 | 0.022705 | 0.060108 | 0.021279 | -0.014565 | 0.012985 | 0.018466 | 0.024240 | 0.014711 | 0.022479 | 23.824 | No |
| rs8071579 | 17 | 3845656 | A/G | 0.052033 | 0.011020 | -0.045770 | 0.022115 | -0.056498 | 0.020018 | -0.012183 | 0.012788 | 0.021582 | 0.023734 | -0.003015 | 0.021217 | 22.294 | No |

**Table S180:** Depressive symptoms → Household income (9 SNPs, 1 at the stricter selection threshold)

| | | | | Exposure | | | | | | Outcome | | | | | | | |
|---|---|---|---|---|---|---|---|---|---|---|---|---|---|---|---|---|---|
| SNP | Chr | Position (bp) | EA/OA | $\hat{\gamma}_o$ | SE | $\hat{\gamma}_f$ | SE | $\hat{\gamma}_m$ | SE | $\hat{\beta}_o$ | SE | $\hat{\beta}_f$ | SE | $\hat{\beta}_m$ | SE | $F$ | Strict |
| rs13403104 | 2 | 216766522 | C/A | -0.165789 | 0.034849 | 0.121943 | 0.070183 | 0.177405 | 0.066254 | 0.046646 | 0.033044 | -0.023586 | 0.066395 | -0.038470 | 0.061931 | 22.632 | No |
| rs11718931 | 3 | 61105630 | T/C | -0.054136 | 0.010976 | 0.021555 | 0.021702 | 0.077158 | 0.019669 | -0.000331 | 0.010283 | 0.008757 | 0.020208 | -0.008692 | 0.018326 | 24.327 | No |
| rs9680883 | 3 | 172262961 | A/G | 0.077945 | 0.016423 | -0.054269 | 0.033664 | -0.086794 | 0.031258 | 0.023213 | 0.015585 | 0.001887 | 0.031679 | -0.029368 | 0.029300 | 22.525 | No |
| rs13115879 | 4 | 108841562 | T/G | -0.130454 | 0.028347 | 0.180318 | 0.056541 | 0.051698 | 0.050997 | 0.029224 | 0.026743 | -0.065274 | 0.051980 | 0.001394 | 0.047011 | 21.179 | No |
| rs333005 | 4 | 172869817 | A/T | -0.061346 | 0.011069 | 0.077344 | 0.021981 | 0.032854 | 0.019856 | 0.017893 | 0.010404 | -0.032748 | 0.020456 | 0.001451 | 0.018444 | 30.715 | Yes |
| rs1060242 | 8 | 67380528 | C/T | -0.049340 | 0.010280 | 0.061287 | 0.020833 | 0.030662 | 0.019289 | -0.010709 | 0.009736 | 0.010473 | 0.019375 | 0.010899 | 0.017881 | 23.036 | No |
| rs11065126 | 12 | 120880707 | A/G | -0.144430 | 0.030950 | 0.152728 | 0.064953 | 0.099403 | 0.061167 | 0.022229 | 0.029142 | -0.061560 | 0.060356 | 0.027261 | 0.056637 | 21.777 | No |
| rs9512739 | 13 | 28102482 | T/G | -0.054443 | 0.011154 | 0.042998 | 0.022705 | 0.060108 | 0.021279 | -0.011156 | 0.010583 | 0.047578 | 0.021166 | -0.022420 | 0.019826 | 23.824 | No |
| rs8071579 | 17 | 3845656 | A/G | 0.052033 | 0.011020 | -0.045770 | 0.022115 | -0.056498 | 0.020018 | -0.014467 | 0.010354 | -0.003552 | 0.020628 | 0.029438 | 0.018666 | 22.294 | No |

**Table S181:** Depressive symptoms → Migraine (9 SNPs, 1 at the stricter selection threshold)

| | | | | Exposure | | | | | | Outcome | | | | | | | |
|---|---|---|---|---|---|---|---|---|---|---|---|---|---|---|---|---|---|
| SNP | Chr | Position (bp) | EA/OA | $\hat{\gamma}_o$ | SE | $\hat{\gamma}_f$ | SE | $\hat{\gamma}_m$ | SE | $\hat{\beta}_o$ | SE | $\hat{\beta}_f$ | SE | $\hat{\beta}_m$ | SE | $F$ | Strict |
| rs13403104 | 2 | 216766522 | C/A | -0.165789 | 0.034849 | 0.121943 | 0.070183 | 0.177405 | 0.066254 | 0.000676 | 0.010733 | -0.020185 | 0.021654 | 0.014108 | 0.020349 | 22.632 | No |
| rs11718931 | 3 | 61105630 | T/C | -0.054136 | 0.010976 | 0.021555 | 0.021702 | 0.077158 | 0.019669 | 0.000309 | 0.003392 | -0.003390 | 0.006722 | 0.001795 | 0.006095 | 24.327 | No |
| rs9680883 | 3 | 172262961 | A/G | 0.077945 | 0.016423 | -0.054269 | 0.033664 | -0.086794 | 0.031258 | -0.003311 | 0.005083 | 0.000031 | 0.010368 | 0.009623 | 0.009675 | 22.525 | No |
| rs13115879 | 4 | 108841562 | T/G | -0.130454 | 0.028347 | 0.180318 | 0.056541 | 0.051698 | 0.050997 | -0.005461 | 0.008742 | 0.005770 | 0.017416 | 0.008648 | 0.015891 | 21.179 | No |
| rs333005 | 4 | 172869817 | A/T | -0.061346 | 0.011069 | 0.077344 | 0.021981 | 0.032854 | 0.019856 | 0.002470 | 0.003421 | -0.007621 | 0.006803 | 0.001048 | 0.006136 | 30.715 | Yes |
| rs1060242 | 8 | 67380528 | C/T | -0.049340 | 0.010280 | 0.061287 | 0.020833 | 0.030662 | 0.019289 | -0.002393 | 0.003170 | 0.007854 | 0.006416 | -0.002635 | 0.005939 | 23.036 | No |
| rs11065126 | 12 | 120880707 | A/G | -0.144430 | 0.030950 | 0.152728 | 0.064953 | 0.099403 | 0.061167 | -0.023665 | 0.009528 | 0.044162 | 0.020170 | -0.001297 | 0.018950 | 21.777 | No |
| rs9512739 | 13 | 28102482 | T/G | -0.054443 | 0.011154 | 0.042998 | 0.022705 | 0.060108 | 0.021279 | 0.000524 | 0.003447 | 0.006660 | 0.007020 | -0.007375 | 0.006588 | 23.824 | No |
| rs8071579 | 17 | 3845656 | A/G | 0.052033 | 0.011020 | -0.045770 | 0.022115 | -0.056498 | 0.020018 | -0.002457 | 0.003409 | 0.001960 | 0.006878 | 0.000828 | 0.006242 | 22.294 | No |

**Table S182:** Depressive symptoms → Morningness (9 SNPs, 1 at the stricter selection threshold)

| | | | | Exposure | | | | | | Outcome | | | | | | | |
|---|---|---|---|---|---|---|---|---|---|---|---|---|---|---|---|---|---|
| SNP | Chr | Position (bp) | EA/OA | $\hat{\gamma}_o$ | SE | $\hat{\gamma}_f$ | SE | $\hat{\gamma}_m$ | SE | $\hat{\beta}_o$ | SE | $\hat{\beta}_f$ | SE | $\hat{\beta}_m$ | SE | $F$ | Strict |
| rs13403104 | 2 | 216766522 | C/A | -0.165789 | 0.034849 | 0.121943 | 0.070183 | 0.177405 | 0.066254 | 0.050030 | 0.033766 | -0.046920 | 0.068340 | -0.058474 | 0.064048 | 22.632 | No |
| rs11718931 | 3 | 61105630 | T/C | -0.054136 | 0.010976 | 0.021555 | 0.021702 | 0.077158 | 0.019669 | 0.021540 | 0.010640 | -0.011689 | 0.021134 | -0.034644 | 0.019181 | 24.327 | No |
| rs9680883 | 3 | 172262961 | A/G | 0.077945 | 0.016423 | -0.054269 | 0.033664 | -0.086794 | 0.031258 | -0.023764 | 0.015985 | 0.029538 | 0.032771 | 0.012867 | 0.030498 | 22.525 | No |
| rs13115879 | 4 | 108841562 | T/G | -0.130454 | 0.028347 | 0.180318 | 0.056541 | 0.051698 | 0.050997 | 0.033746 | 0.027520 | -0.004946 | 0.054704 | -0.070174 | 0.049776 | 21.179 | No |
| rs333005 | 4 | 172869817 | A/T | -0.061346 | 0.011069 | 0.077344 | 0.021981 | 0.032854 | 0.019856 | 0.001230 | 0.010740 | -0.030602 | 0.021379 | 0.022921 | 0.019317 | 30.715 | Yes |
| rs1060242 | 8 | 67380528 | C/T | -0.049340 | 0.010280 | 0.061287 | 0.020833 | 0.030662 | 0.019289 | 0.015098 | 0.009973 | -0.029917 | 0.020245 | 0.009675 | 0.018731 | 23.036 | No |
| rs11065126 | 12 | 120880707 | A/G | -0.144430 | 0.030950 | 0.152728 | 0.064953 | 0.099403 | 0.061167 | -0.024438 | 0.029960 | -0.061648 | 0.063297 | 0.103957 | 0.059604 | 21.777 | No |
| rs9512739 | 13 | 28102482 | T/G | -0.054443 | 0.011154 | 0.042998 | 0.022705 | 0.060108 | 0.021279 | -0.023763 | 0.010836 | -0.002169 | 0.022026 | 0.034332 | 0.020669 | 23.824 | No |
| rs8071579 | 17 | 3845656 | A/G | 0.052033 | 0.011020 | -0.045770 | 0.022115 | -0.056498 | 0.020018 | -0.007967 | 0.010686 | 0.037445 | 0.021546 | -0.020596 | 0.019538 | 22.294 | No |

**Table S183:** Depressive symptoms → Myopia (9 SNPs, 1 at the stricter selection threshold)

| | | | | Exposure | | | | | | Outcome | | | | | | | |
|---|---|---|---|---|---|---|---|---|---|---|---|---|---|---|---|---|---|
| SNP | Chr | Position (bp) | EA/OA | $\hat{\gamma}_o$ | SE | $\hat{\gamma}_f$ | SE | $\hat{\gamma}_m$ | SE | $\hat{\beta}_o$ | SE | $\hat{\beta}_f$ | SE | $\hat{\beta}_m$ | SE | $F$ | Strict |
| rs13403104 | 2 | 216766522 | C/A | -0.165789 | 0.034849 | 0.121943 | 0.070183 | 0.177405 | 0.066254 | 0.008151 | 0.024390 | -0.032357 | 0.043657 | 0.004544 | 0.039256 | 22.632 | No |
| rs11718931 | 3 | 61105630 | T/C | -0.054136 | 0.010976 | 0.021555 | 0.021702 | 0.077158 | 0.019669 | 0.000835 | 0.007864 | 0.009793 | 0.013786 | -0.011555 | 0.012222 | 24.327 | No |
| rs9680883 | 3 | 172262961 | A/G | 0.077945 | 0.016423 | -0.054269 | 0.033664 | -0.086794 | 0.031258 | -0.005934 | 0.011886 | -0.021290 | 0.021433 | 0.028669 | 0.019804 | 22.525 | No |
| rs13115879 | 4 | 108841562 | T/G | -0.130454 | 0.028347 | 0.180318 | 0.056541 | 0.051698 | 0.050997 | -0.042189 | 0.020922 | 0.020429 | 0.036169 | 0.088460 | 0.033620 | 21.179 | No |
| rs333005 | 4 | 172869817 | A/T | -0.061346 | 0.011069 | 0.077344 | 0.021981 | 0.032854 | 0.019856 | 0.005163 | 0.007993 | -0.019832 | 0.014089 | 0.010175 | 0.012426 | 30.715 | Yes |
| rs1060242 | 8 | 67380528 | C/T | -0.049340 | 0.010280 | 0.061287 | 0.020833 | 0.030662 | 0.019289 | 0.008606 | 0.007401 | -0.015650 | 0.013254 | 0.002089 | 0.012009 | 23.036 | No |
| rs11065126 | 12 | 120880707 | A/G | -0.144430 | 0.030950 | 0.152728 | 0.064953 | 0.099403 | 0.061167 | -0.000544 | 0.022291 | -0.025530 | 0.040885 | 0.031598 | 0.038205 | 21.777 | No |
| rs9512739 | 13 | 28102482 | T/G | -0.054443 | 0.011154 | 0.042998 | 0.022705 | 0.060108 | 0.021279 | -0.002508 | 0.008027 | -0.008086 | 0.014335 | 0.011746 | 0.013293 | 23.824 | No |
| rs8071579 | 17 | 3845656 | A/G | 0.052033 | 0.011020 | -0.045770 | 0.022115 | -0.056498 | 0.020018 | -0.012138 | 0.007912 | 0.003448 | 0.014161 | 0.013512 | 0.012667 | 22.294 | No |

**Table S184:** Depressive symptoms → Neuroticism (9 SNPs, 1 at the stricter selection threshold)

| | | | | Exposure | | | | | | Outcome | | | | | | | |
|---|---|---|---|---|---|---|---|---|---|---|---|---|---|---|---|---|---|
| SNP | Chr | Position (bp) | EA/OA | $\hat{\gamma}_o$ | SE | $\hat{\gamma}_f$ | SE | $\hat{\gamma}_m$ | SE | $\hat{\beta}_o$ | SE | $\hat{\beta}_f$ | SE | $\hat{\beta}_m$ | SE | $F$ | Strict |
| rs13403104 | 2 | 216766522 | C/A | -0.165789 | 0.034849 | 0.121943 | 0.070183 | 0.177405 | 0.066254 | -0.051054 | 0.036867 | -0.059842 | 0.074805 | 0.123899 | 0.069893 | 22.632 | No |
| rs11718931 | 3 | 61105630 | T/C | -0.054136 | 0.010976 | 0.021555 | 0.021702 | 0.077158 | 0.019669 | -0.040675 | 0.011743 | 0.019082 | 0.023098 | 0.058726 | 0.020888 | 24.327 | No |
| rs9680883 | 3 | 172262961 | A/G | 0.077945 | 0.016423 | -0.054269 | 0.033664 | -0.086794 | 0.031258 | 0.026147 | 0.017596 | -0.001589 | 0.036034 | -0.047233 | 0.033350 | 22.525 | No |
| rs13115879 | 4 | 108841562 | T/G | -0.130454 | 0.028347 | 0.180318 | 0.056541 | 0.051698 | 0.050997 | -0.072746 | 0.030574 | 0.091521 | 0.060257 | 0.049214 | 0.054123 | 21.179 | No |
| rs333005 | 4 | 172869817 | A/T | -0.061346 | 0.011069 | 0.077344 | 0.021981 | 0.032854 | 0.019856 | -0.039642 | 0.011856 | 0.047793 | 0.023336 | 0.015899 | 0.021017 | 30.715 | Yes |
| rs1060242 | 8 | 67380528 | C/T | -0.049340 | 0.010280 | 0.061287 | 0.020833 | 0.030662 | 0.019289 | -0.030417 | 0.010984 | 0.033345 | 0.022044 | 0.021311 | 0.020343 | 23.036 | No |
| rs11065126 | 12 | 120880707 | A/G | -0.144430 | 0.030950 | 0.152728 | 0.064953 | 0.099403 | 0.061167 | -0.115200 | 0.032682 | 0.112876 | 0.068706 | 0.113933 | 0.064849 | 21.777 | No |
| rs9512739 | 13 | 28102482 | T/G | -0.054443 | 0.011154 | 0.042998 | 0.022705 | 0.060108 | 0.021279 | 0.000413 | 0.011903 | -0.027547 | 0.023952 | 0.025888 | 0.022424 | 23.824 | No |
| rs8071579 | 17 | 3845656 | A/G | 0.052033 | 0.011020 | -0.045770 | 0.022115 | -0.056498 | 0.020018 | 0.015237 | 0.011784 | -0.027015 | 0.023490 | -0.004205 | 0.021277 | 22.294 | No |

**Table S185:** Depressive symptoms → Non-HDL cholesterol (9 SNPs, 1 at the stricter selection threshold)

| | | | | Exposure | | | | | | Outcome | | | | | | | |
|---|---|---|---|---|---|---|---|---|---|---|---|---|---|---|---|---|---|
| SNP | Chr | Position (bp) | EA/OA | $\hat{\gamma}_o$ | SE | $\hat{\gamma}_f$ | SE | $\hat{\gamma}_m$ | SE | $\hat{\beta}_o$ | SE | $\hat{\beta}_f$ | SE | $\hat{\beta}_m$ | SE | $F$ | Strict |
| rs13403104 | 2 | 216766522 | C/A | -0.165789 | 0.034849 | 0.121943 | 0.070183 | 0.177405 | 0.066254 | -0.116498 | 0.034254 | 0.168960 | 0.069662 | 0.067887 | 0.065520 | 22.632 | No |
| rs11718931 | 3 | 61105630 | T/C | -0.054136 | 0.010976 | 0.021555 | 0.021702 | 0.077158 | 0.019669 | 0.001038 | 0.010697 | -0.014313 | 0.021368 | 0.008511 | 0.019441 | 24.327 | No |
| rs9680883 | 3 | 172262961 | A/G | 0.077945 | 0.016423 | -0.054269 | 0.033664 | -0.086794 | 0.031258 | 0.025553 | 0.016087 | -0.020754 | 0.033150 | -0.016786 | 0.030940 | 22.525 | No |
| rs13115879 | 4 | 108841562 | T/G | -0.130454 | 0.028347 | 0.180318 | 0.056541 | 0.051698 | 0.050997 | -0.009519 | 0.027878 | 0.045175 | 0.056021 | -0.027968 | 0.051020 | 21.179 | No |
| rs333005 | 4 | 172869817 | A/T | -0.061346 | 0.011069 | 0.077344 | 0.021981 | 0.032854 | 0.019856 | 0.016908 | 0.010807 | -0.022870 | 0.021631 | -0.012569 | 0.019615 | 30.715 | Yes |
| rs1060242 | 8 | 67380528 | C/T | -0.049340 | 0.010280 | 0.061287 | 0.020833 | 0.030662 | 0.019289 | 0.008625 | 0.010087 | 0.025342 | 0.020578 | -0.028570 | 0.019053 | 23.036 | No |
| rs11065126 | 12 | 120880707 | A/G | -0.144430 | 0.030950 | 0.152728 | 0.064953 | 0.099403 | 0.061167 | 0.069548 | 0.030169 | -0.054115 | 0.064253 | -0.011854 | 0.060465 | 21.777 | No |
| rs9512739 | 13 | 28102482 | T/G | -0.054443 | 0.011154 | 0.042998 | 0.022705 | 0.060108 | 0.021279 | -0.015906 | 0.010975 | 0.016417 | 0.022414 | 0.011861 | 0.021034 | 23.824 | No |
| rs8071579 | 17 | 3845656 | A/G | 0.052033 | 0.011020 | -0.045770 | 0.022115 | -0.056498 | 0.020018 | 0.018285 | 0.010727 | -0.022838 | 0.021845 | -0.020434 | 0.019893 | 22.294 | No |

**Table S186:** Depressive symptoms → Number of children (9 SNPs, 1 at the stricter selection threshold)

| | | | | Exposure | | | | | | Outcome | | | | | | | |
|---|---|---|---|---|---|---|---|---|---|---|---|---|---|---|---|---|---|
| SNP | Chr | Position (bp) | EA/OA | $\hat{\gamma}_o$ | SE | $\hat{\gamma}_f$ | SE | $\hat{\gamma}_m$ | SE | $\hat{\beta}_o$ | SE | $\hat{\beta}_f$ | SE | $\hat{\beta}_m$ | SE | $F$ | Strict |
| rs13403104 | 2 | 216766522 | C/A | -0.165789 | 0.034849 | 0.121943 | 0.070183 | 0.177405 | 0.066254 | -0.001138 | 0.033461 | -0.010037 | 0.067774 | 0.010963 | 0.063706 | 22.632 | No |
| rs11718931 | 3 | 61105630 | T/C | -0.054136 | 0.010976 | 0.021555 | 0.021702 | 0.077158 | 0.019669 | -0.000371 | 0.010532 | -0.001121 | 0.020945 | -0.000798 | 0.019005 | 24.327 | No |
| rs9680883 | 3 | 172262961 | A/G | 0.077945 | 0.016423 | -0.054269 | 0.033664 | -0.086794 | 0.031258 | 0.009961 | 0.015826 | -0.005220 | 0.032474 | -0.020117 | 0.030221 | 22.525 | No |
| rs13115879 | 4 | 108841562 | T/G | -0.130454 | 0.028347 | 0.180318 | 0.056541 | 0.051698 | 0.050997 | -0.026115 | 0.027296 | 0.043678 | 0.054279 | 0.005118 | 0.049470 | 21.179 | No |
| rs333005 | 4 | 172869817 | A/T | -0.061346 | 0.011069 | 0.077344 | 0.021981 | 0.032854 | 0.019856 | -0.006008 | 0.010624 | 0.005115 | 0.021189 | -0.012751 | 0.019149 | 30.715 | Yes |
| rs1060242 | 8 | 67380528 | C/T | -0.049340 | 0.010280 | 0.061287 | 0.020833 | 0.030662 | 0.019289 | 0.004734 | 0.009873 | -0.007359 | 0.020072 | -0.004542 | 0.018572 | 23.036 | No |
| rs11065126 | 12 | 120880707 | A/G | -0.144430 | 0.030950 | 0.152728 | 0.064953 | 0.099403 | 0.061167 | -0.013472 | 0.029624 | 0.023645 | 0.062753 | -0.020554 | 0.059096 | 21.777 | No |
| rs9512739 | 13 | 28102482 | T/G | -0.054443 | 0.011154 | 0.042998 | 0.022705 | 0.060108 | 0.021279 | 0.010306 | 0.010733 | -0.017664 | 0.021839 | -0.005209 | 0.020489 | 23.824 | No |
| rs8071579 | 17 | 3845656 | A/G | 0.052033 | 0.011020 | -0.045770 | 0.022115 | -0.056498 | 0.020018 | 0.017065 | 0.010577 | -0.014900 | 0.021351 | -0.013714 | 0.019366 | 22.294 | No |

**Table S187:** Depressive symptoms → Self-rated health (9 SNPs, 1 at the stricter selection threshold)

| | | | | Exposure | | | | | | Outcome | | | | | | | |
|---|---|---|---|---|---|---|---|---|---|---|---|---|---|---|---|---|---|
| SNP | Chr | Position (bp) | EA/OA | $\hat{\gamma}_o$ | SE | $\hat{\gamma}_f$ | SE | $\hat{\gamma}_m$ | SE | $\hat{\beta}_o$ | SE | $\hat{\beta}_f$ | SE | $\hat{\beta}_m$ | SE | $F$ | Strict |
| rs13403104 | 2 | 216766522 | C/A | -0.165789 | 0.034849 | 0.121943 | 0.070183 | 0.177405 | 0.066254 | 0.075738 | 0.033626 | -0.086446 | 0.068065 | -0.045320 | 0.063783 | 22.632 | No |
| rs11718931 | 3 | 61105630 | T/C | -0.054136 | 0.010976 | 0.021555 | 0.021702 | 0.077158 | 0.019669 | 0.011265 | 0.010560 | -0.020664 | 0.020984 | -0.003213 | 0.019058 | 24.327 | No |
| rs9680883 | 3 | 172262961 | A/G | 0.077945 | 0.016423 | -0.054269 | 0.033664 | -0.086794 | 0.031258 | -0.010289 | 0.015893 | -0.024266 | 0.032583 | 0.042878 | 0.030333 | 22.525 | No |
| rs13115879 | 4 | 108841562 | T/G | -0.130454 | 0.028347 | 0.180318 | 0.056541 | 0.051698 | 0.050997 | 0.052952 | 0.027404 | -0.124066 | 0.054502 | 0.019456 | 0.049529 | 21.179 | No |
| rs333005 | 4 | 172869817 | A/T | -0.061346 | 0.011069 | 0.077344 | 0.021981 | 0.032854 | 0.019856 | 0.007857 | 0.010659 | 0.018372 | 0.021251 | -0.021481 | 0.019224 | 30.715 | Yes |
| rs1060242 | 8 | 67380528 | C/T | -0.049340 | 0.010280 | 0.061287 | 0.020833 | 0.030662 | 0.019289 | 0.025238 | 0.009923 | -0.040786 | 0.020130 | -0.000095 | 0.018624 | 23.036 | No |
| rs11065126 | 12 | 120880707 | A/G | -0.144430 | 0.030950 | 0.152728 | 0.064953 | 0.099403 | 0.061167 | 0.014956 | 0.029849 | -0.003684 | 0.062983 | 0.000343 | 0.059293 | 21.777 | No |
| rs9512739 | 13 | 28102482 | T/G | -0.054443 | 0.011154 | 0.042998 | 0.022705 | 0.060108 | 0.021279 | 0.034275 | 0.010784 | -0.000008 | 0.021931 | -0.065035 | 0.020581 | 23.824 | No |
| rs8071579 | 17 | 3845656 | A/G | 0.052033 | 0.011020 | -0.045770 | 0.022115 | -0.056498 | 0.020018 | -0.003656 | 0.010606 | 0.004124 | 0.021401 | 0.003476 | 0.019419 | 22.294 | No |

**Table S188:** Depressive symptoms → Subjective well-being (9 SNPs, 1 at the stricter selection threshold)

| | | | | Exposure | | | | | | Outcome | | | | | | | |
|---|---|---|---|---|---|---|---|---|---|---|---|---|---|---|---|---|---|
| SNP | Chr | Position (bp) | EA/OA | $\hat{\gamma}_o$ | SE | $\hat{\gamma}_f$ | SE | $\hat{\gamma}_m$ | SE | $\hat{\beta}_o$ | SE | $\hat{\beta}_f$ | SE | $\hat{\beta}_m$ | SE | $F$ | Strict |
| rs13403104 | 2 | 216766522 | C/A | -0.165789 | 0.034849 | 0.121943 | 0.070183 | 0.177405 | 0.066254 | 0.098301 | 0.053315 | -0.018519 | 0.101735 | -0.149652 | 0.096370 | 22.632 | No |
| rs11718931 | 3 | 61105630 | T/C | -0.054136 | 0.010976 | 0.021555 | 0.021702 | 0.077158 | 0.019669 | 0.074443 | 0.016996 | -0.059075 | 0.033063 | -0.076541 | 0.030367 | 24.327 | No |
| rs9680883 | 3 | 172262961 | A/G | 0.077945 | 0.016423 | -0.054269 | 0.033664 | -0.086794 | 0.031258 | -0.005432 | 0.025550 | -0.032349 | 0.051524 | 0.037628 | 0.048910 | 22.525 | No |
| rs13115879 | 4 | 108841562 | T/G | -0.130454 | 0.028347 | 0.180318 | 0.056541 | 0.051698 | 0.050997 | 0.057660 | 0.044372 | -0.176169 | 0.085885 | 0.062362 | 0.078333 | 21.179 | No |
| rs333005 | 4 | 172869817 | A/T | -0.061346 | 0.011069 | 0.077344 | 0.021981 | 0.032854 | 0.019856 | 0.011994 | 0.017253 | 0.019928 | 0.033979 | -0.030314 | 0.030803 | 30.715 | Yes |
| rs1060242 | 8 | 67380528 | C/T | -0.049340 | 0.010280 | 0.061287 | 0.020833 | 0.030662 | 0.019289 | 0.030677 | 0.015881 | -0.011599 | 0.031361 | -0.036074 | 0.029292 | 23.036 | No |
| rs11065126 | 12 | 120880707 | A/G | -0.144430 | 0.030950 | 0.152728 | 0.064953 | 0.099403 | 0.061167 | 0.076802 | 0.047486 | -0.179939 | 0.099946 | -0.006151 | 0.095957 | 21.777 | No |
| rs9512739 | 13 | 28102482 | T/G | -0.054443 | 0.011154 | 0.042998 | 0.022705 | 0.060108 | 0.021279 | 0.048018 | 0.017268 | -0.018438 | 0.035155 | -0.064695 | 0.033147 | 23.824 | No |
| rs8071579 | 17 | 3845656 | A/G | 0.052033 | 0.011020 | -0.045770 | 0.022115 | -0.056498 | 0.020018 | 0.006071 | 0.017198 | -0.023737 | 0.034424 | 0.021612 | 0.031727 | 22.294 | No |

**Table S189:** Depressive symptoms → Systolic blood pressure (9 SNPs, 1 at the stricter selection threshold)

| | | | | Exposure | | | | | | Outcome | | | | | | | |
|---|---|---|---|---|---|---|---|---|---|---|---|---|---|---|---|---|---|
| SNP | Chr | Position (bp) | EA/OA | $\hat{\gamma}_o$ | SE | $\hat{\gamma}_f$ | SE | $\hat{\gamma}_m$ | SE | $\hat{\beta}_o$ | SE | $\hat{\beta}_f$ | SE | $\hat{\beta}_m$ | SE | $F$ | Strict |
| rs13403104 | 2 | 216766522 | C/A | -0.165789 | 0.034849 | 0.121943 | 0.070183 | 0.177405 | 0.066254 | -0.053901 | 0.033549 | 0.070894 | 0.068287 | 0.034452 | 0.064033 | 22.632 | No |
| rs11718931 | 3 | 61105630 | T/C | -0.054136 | 0.010976 | 0.021555 | 0.021702 | 0.077158 | 0.019669 | 0.002122 | 0.010508 | 0.004297 | 0.021073 | 0.000120 | 0.019183 | 24.327 | No |
| rs9680883 | 3 | 172262961 | A/G | 0.077945 | 0.016423 | -0.054269 | 0.033664 | -0.086794 | 0.031258 | -0.000469 | 0.015851 | -0.019054 | 0.032772 | 0.018514 | 0.030536 | 22.525 | No |
| rs13115879 | 4 | 108841562 | T/G | -0.130454 | 0.028347 | 0.180318 | 0.056541 | 0.051698 | 0.050997 | -0.014736 | 0.027322 | 0.097588 | 0.054655 | -0.039130 | 0.049923 | 21.179 | No |
| rs333005 | 4 | 172869817 | A/T | -0.061346 | 0.011069 | 0.077344 | 0.021981 | 0.032854 | 0.019856 | 0.005207 | 0.010620 | -0.020055 | 0.021330 | 0.005382 | 0.019329 | 30.715 | Yes |
| rs1060242 | 8 | 67380528 | C/T | -0.049340 | 0.010280 | 0.061287 | 0.020833 | 0.030662 | 0.019289 | 0.004435 | 0.009918 | 0.000258 | 0.020249 | -0.018364 | 0.018747 | 23.036 | No |
| rs11065126 | 12 | 120880707 | A/G | -0.144430 | 0.030950 | 0.152728 | 0.064953 | 0.099403 | 0.061167 | 0.038620 | 0.029740 | 0.002916 | 0.063107 | -0.077342 | 0.059520 | 21.777 | No |
| rs9512739 | 13 | 28102482 | T/G | -0.054443 | 0.011154 | 0.042998 | 0.022705 | 0.060108 | 0.021279 | 0.002640 | 0.010784 | 0.012891 | 0.022036 | -0.017494 | 0.020686 | 23.824 | No |
| rs8071579 | 17 | 3845656 | A/G | 0.052033 | 0.011020 | -0.045770 | 0.022115 | -0.056498 | 0.020018 | -0.000211 | 0.010565 | -0.008216 | 0.021483 | 0.006080 | 0.019545 | 22.294 | No |

### Diastolic blood pressure

**Table S190:** Diastolic blood pressure $\rightarrow$ Age at first birth (10 SNPs, 0 at the stricter selection threshold)

| | | | | Exposure | | | | | | Outcome | | | | | | | |
|---|---|---|---|---|---|---|---|---|---|---|---|---|---|---|---|---|---|
| SNP | Chr | Position (bp) | EA/OA | $\hat{\gamma}_o$ | SE | $\hat{\gamma}_f$ | SE | $\hat{\gamma}_m$ | SE | $\hat{\beta}_o$ | SE | $\hat{\beta}_f$ | SE | $\hat{\beta}_m$ | SE | $F$ | Strict |
| rs28797622 | 1 | 197039800 | G/T | -0.051821 | 0.011147 | 0.029309 | 0.022967 | 0.052751 | 0.020955 | 0.010837 | 0.017266 | -0.029592 | 0.037069 | 0.003945 | 0.033733 | 21.612 | No |
| rs115821013 | 4 | 154033069 | A/G | -0.135220 | 0.026996 | 0.142983 | 0.054184 | 0.120903 | 0.051079 | 0.036258 | 0.041943 | 0.007213 | 0.087690 | -0.072156 | 0.081108 | 25.089 | No |
| rs142639572 | 6 | 127171051 | C/T | 0.049024 | 0.010384 | -0.040127 | 0.021122 | 0.005133 | 0.019250 | 0.016972 | 0.016053 | -0.017046 | 0.034371 | -0.010650 | 0.031052 | 22.289 | No |
| rs215122 | 7 | 18295790 | T/C | -0.045824 | 0.009892 | 0.050972 | 0.020133 | 0.028120 | 0.018809 | 0.012125 | 0.015369 | -0.004322 | 0.031944 | -0.017178 | 0.029626 | 21.459 | No |
| rs72831345 | 10 | 63518748 | A/G | -0.065050 | 0.014213 | 0.020475 | 0.029155 | 0.020493 | 0.026747 | -0.051740 | 0.021958 | 0.048168 | 0.046547 | 0.059909 | 0.042990 | 20.947 | No |
| rs607562 | 11 | 100624538 | G/T | 0.055013 | 0.011791 | -0.018344 | 0.023850 | -0.006562 | 0.021864 | 0.004218 | 0.018291 | -0.013735 | 0.037968 | -0.003809 | 0.035031 | 21.769 | No |
| rs2728553 | 12 | 20217448 | G/T | 0.067365 | 0.012689 | -0.032311 | 0.025813 | -0.054058 | 0.023594 | -0.014206 | 0.019732 | -0.013531 | 0.041942 | 0.044330 | 0.037805 | 28.185 | No |
| rs7302981 | 12 | 50537815 | G/A | -0.053566 | 0.010284 | 0.022684 | 0.020751 | 0.028680 | 0.019396 | -0.011601 | 0.015842 | -0.021459 | 0.033214 | 0.037029 | 0.031223 | 27.130 | No |
| rs7497304 | 15 | 91429176 | T/G | 0.054265 | 0.010530 | -0.049505 | 0.021507 | 0.010984 | 0.020326 | -0.016184 | 0.016084 | -0.000454 | 0.034184 | 0.035677 | 0.031935 | 26.557 | No |
| rs236720 | 20 | 57702611 | A/C | -0.072719 | 0.015224 | -0.000304 | 0.031068 | 0.055620 | 0.029076 | 0.028203 | 0.023580 | -0.054306 | 0.050349 | 0.005254 | 0.047456 | 22.816 | No |

**Table S191:** Diastolic blood pressure $\rightarrow$ Age at menarche (10 SNPs, 0 at the stricter selection threshold)

| | | | | Exposure | | | | | | Outcome | | | | | | | |
|---|---|---|---|---|---|---|---|---|---|---|---|---|---|---|---|---|---|
| SNP | Chr | Position (bp) | EA/OA | $\hat{\gamma}_o$ | SE | $\hat{\gamma}_f$ | SE | $\hat{\gamma}_m$ | SE | $\hat{\beta}_o$ | SE | $\hat{\beta}_f$ | SE | $\hat{\beta}_m$ | SE | $F$ | Strict |
| rs28797622 | 1 | 197039800 | G/T | -0.051821 | 0.011147 | 0.029309 | 0.022967 | 0.052751 | 0.020955 | -0.010281 | 0.014800 | 0.027029 | 0.030205 | 0.003374 | 0.027314 | 21.612 | No |
| rs115821013 | 4 | 154033069 | A/G | -0.135220 | 0.026996 | 0.142983 | 0.054184 | 0.120903 | 0.051079 | -0.011010 | 0.036211 | 0.108701 | 0.071513 | -0.077556 | 0.066794 | 25.089 | No |
| rs142639572 | 6 | 127171051 | C/T | 0.049024 | 0.010384 | -0.040127 | 0.021122 | 0.005133 | 0.019250 | -0.011431 | 0.013788 | 0.010648 | 0.027508 | -0.000426 | 0.024749 | 22.289 | No |
| rs215122 | 7 | 18295790 | T/C | -0.045824 | 0.009892 | 0.050972 | 0.020133 | 0.028120 | 0.018809 | 0.008898 | 0.013122 | -0.042502 | 0.026231 | 0.010406 | 0.024312 | 21.459 | No |
| rs72831345 | 10 | 63518748 | A/G | -0.065050 | 0.014213 | 0.020475 | 0.029155 | 0.020493 | 0.026747 | -0.031052 | 0.018855 | 0.066850 | 0.037582 | -0.023543 | 0.034239 | 20.947 | No |
| rs607562 | 11 | 100624538 | G/T | 0.055013 | 0.011791 | -0.018344 | 0.023850 | -0.006562 | 0.021864 | -0.009790 | 0.015624 | 0.058449 | 0.031144 | -0.049067 | 0.028532 | 21.769 | No |
| rs2728553 | 12 | 20217448 | G/T | 0.067365 | 0.012689 | -0.032311 | 0.025813 | -0.054058 | 0.023594 | 0.011419 | 0.016943 | -0.031797 | 0.033949 | 0.015145 | 0.030437 | 28.185 | No |
| rs7302981 | 12 | 50537815 | G/A | -0.053566 | 0.010284 | 0.022684 | 0.020751 | 0.028680 | 0.019396 | 0.021105 | 0.013563 | -0.025363 | 0.026918 | -0.010698 | 0.025069 | 27.130 | No |
| rs7497304 | 15 | 91429176 | T/G | 0.054265 | 0.010530 | -0.049505 | 0.021507 | 0.010984 | 0.020326 | 0.000729 | 0.013826 | 0.006365 | 0.027873 | -0.003946 | 0.026171 | 26.557 | No |
| rs236720 | 20 | 57702611 | A/C | -0.072719 | 0.015224 | -0.000304 | 0.031068 | 0.055620 | 0.029076 | -0.015609 | 0.020132 | -0.008472 | 0.040488 | 0.004129 | 0.038304 | 22.816 | No |

**Table S192:** Diastolic blood pressure → Asthma (10 SNPs, 0 at the stricter selection threshold)

| | | | | Exposure | | | | | | Outcome | | | | | | | |
|---|---|---|---|---|---|---|---|---|---|---|---|---|---|---|---|---|---|
| SNP | Chr | Position (bp) | EA/OA | $\hat{\gamma}_o$ | SE | $\hat{\gamma}_f$ | SE | $\hat{\gamma}_m$ | SE | $\hat{\beta}_o$ | SE | $\hat{\beta}_f$ | SE | $\hat{\beta}_m$ | SE | $F$ | Strict |
| rs28797622 | 1 | 197039800 | G/T | -0.051821 | 0.011147 | 0.029309 | 0.022967 | 0.052751 | 0.020955 | 0.001808 | 0.004181 | -0.009230 | 0.008495 | 0.005889 | 0.007735 | 21.612 | No |
| rs115821013 | 4 | 154033069 | A/G | -0.135220 | 0.026996 | 0.142983 | 0.054184 | 0.120903 | 0.051079 | 0.008294 | 0.010065 | 0.008339 | 0.020003 | -0.020261 | 0.018827 | 25.089 | No |
| rs142639572 | 6 | 127171051 | C/T | 0.049024 | 0.010384 | -0.040127 | 0.021122 | 0.005133 | 0.019250 | 0.000726 | 0.003895 | -0.006335 | 0.007801 | 0.006987 | 0.007092 | 22.289 | No |
| rs215122 | 7 | 18295790 | T/C | -0.045824 | 0.009892 | 0.050972 | 0.020133 | 0.028120 | 0.018809 | -0.000123 | 0.003691 | 0.013027 | 0.007425 | -0.013258 | 0.006924 | 21.459 | No |
| rs72831345 | 10 | 63518748 | A/G | -0.065050 | 0.014213 | 0.020475 | 0.029155 | 0.020493 | 0.026747 | -0.002518 | 0.005313 | 0.006580 | 0.010775 | -0.003024 | 0.009863 | 20.947 | No |
| rs607562 | 11 | 100624538 | G/T | 0.055013 | 0.011791 | -0.018344 | 0.023850 | -0.006562 | 0.021864 | 0.001753 | 0.004418 | -0.006268 | 0.008819 | 0.001979 | 0.008071 | 21.769 | No |
| rs2728553 | 12 | 20217448 | G/T | 0.067365 | 0.012689 | -0.032311 | 0.025813 | -0.054058 | 0.023594 | -0.001737 | 0.004755 | 0.003852 | 0.009549 | 0.001959 | 0.008707 | 28.185 | No |
| rs7302981 | 12 | 50537815 | G/A | -0.053566 | 0.010284 | 0.022684 | 0.020751 | 0.028680 | 0.019396 | -0.004406 | 0.003833 | 0.000034 | 0.007660 | 0.006919 | 0.007153 | 27.130 | No |
| rs7497304 | 15 | 91429176 | T/G | 0.054265 | 0.010530 | -0.049505 | 0.021507 | 0.010984 | 0.020326 | -0.006247 | 0.003921 | 0.012064 | 0.007925 | -0.006973 | 0.007484 | 26.557 | No |
| rs236720 | 20 | 57702611 | A/C | -0.072719 | 0.015224 | -0.000304 | 0.031068 | 0.055620 | 0.029076 | -0.000142 | 0.005676 | -0.012480 | 0.011454 | 0.015026 | 0.010707 | 22.816 | No |

**Table S193:** Diastolic blood pressure → BMI (10 SNPs, 0 at the stricter selection threshold)

| | | | | Exposure | | | | | | Outcome | | | | | | | |
|---|---|---|---|---|---|---|---|---|---|---|---|---|---|---|---|---|---|
| SNP | Chr | Position (bp) | EA/OA | $\hat{\gamma}_o$ | SE | $\hat{\gamma}_f$ | SE | $\hat{\gamma}_m$ | SE | $\hat{\beta}_o$ | SE | $\hat{\beta}_f$ | SE | $\hat{\beta}_m$ | SE | $F$ | Strict |
| rs28797622 | 1 | 197039800 | G/T | -0.051821 | 0.011147 | 0.029309 | 0.022967 | 0.052751 | 0.020955 | -0.022949 | 0.010759 | 0.010399 | 0.022146 | 0.014131 | 0.020224 | 21.612 | No |
| rs115821013 | 4 | 154033069 | A/G | -0.135220 | 0.026996 | 0.142983 | 0.054184 | 0.120903 | 0.051079 | -0.075962 | 0.026172 | 0.121491 | 0.052436 | 0.043222 | 0.049274 | 25.089 | No |
| rs142639572 | 6 | 127171051 | C/T | 0.049024 | 0.010384 | -0.040127 | 0.021122 | 0.005133 | 0.019250 | 0.006551 | 0.010008 | -0.040292 | 0.020308 | 0.019540 | 0.018510 | 22.289 | No |
| rs215122 | 7 | 18295790 | T/C | -0.045824 | 0.009892 | 0.050972 | 0.020133 | 0.028120 | 0.018809 | -0.019068 | 0.009574 | 0.036398 | 0.019399 | -0.006248 | 0.018138 | 21.459 | No |
| rs72831345 | 10 | 63518748 | A/G | -0.065050 | 0.014213 | 0.020475 | 0.029155 | 0.020493 | 0.026747 | -0.001594 | 0.013748 | 0.000868 | 0.028132 | 0.016959 | 0.025815 | 20.947 | No |
| rs607562 | 11 | 100624538 | G/T | 0.055013 | 0.011791 | -0.018344 | 0.023850 | -0.006562 | 0.021864 | 0.007622 | 0.011397 | 0.002753 | 0.022975 | -0.018729 | 0.021079 | 21.769 | No |
| rs2728553 | 12 | 20217448 | G/T | 0.067365 | 0.012689 | -0.032311 | 0.025813 | -0.054058 | 0.023594 | 0.006751 | 0.012265 | -0.013143 | 0.024859 | -0.006240 | 0.022738 | 28.185 | No |
| rs7302981 | 12 | 50537815 | G/A | -0.053566 | 0.010284 | 0.022684 | 0.020751 | 0.028680 | 0.019396 | -0.017177 | 0.009955 | 0.010705 | 0.020036 | 0.027566 | 0.018737 | 27.130 | No |
| rs7497304 | 15 | 91429176 | T/G | 0.054265 | 0.010530 | -0.049505 | 0.021507 | 0.010984 | 0.020326 | 0.006953 | 0.010201 | -0.039491 | 0.020716 | 0.019718 | 0.019588 | 26.557 | No |
| rs236720 | 20 | 57702611 | A/C | -0.072719 | 0.015224 | -0.000304 | 0.031068 | 0.055620 | 0.029076 | 0.006045 | 0.014742 | -0.020751 | 0.029948 | 0.015593 | 0.028020 | 22.816 | No |

**Table S194:** Diastolic blood pressure → Cigarettes per day (10 SNPs, 0 at the stricter selection threshold)

| | | | | Exposure | | | | | | Outcome | | | | | | | |
|---|---|---|---|---|---|---|---|---|---|---|---|---|---|---|---|---|---|
| SNP | Chr | Position (bp) | EA/OA | $\hat{\gamma}_o$ | SE | $\hat{\gamma}_f$ | SE | $\hat{\gamma}_m$ | SE | $\hat{\beta}_o$ | SE | $\hat{\beta}_f$ | SE | $\hat{\beta}_m$ | SE | $F$ | Strict |
| rs28797622 | 1 | 197039800 | G/T | -0.051821 | 0.011147 | 0.029309 | 0.022967 | 0.052751 | 0.020955 | 0.023458 | 0.020162 | -0.076960 | 0.044720 | 0.052522 | 0.040647 | 21.612 | No |
| rs115821013 | 4 | 154033069 | A/G | -0.135220 | 0.026996 | 0.142983 | 0.054184 | 0.120903 | 0.051079 | -0.008101 | 0.051540 | 0.012968 | 0.106129 | -0.017808 | 0.098008 | 25.089 | No |
| rs142639572 | 6 | 127171051 | C/T | 0.049024 | 0.010384 | -0.040127 | 0.021122 | 0.005133 | 0.019250 | -0.005468 | 0.018696 | -0.019028 | 0.039343 | 0.029384 | 0.035833 | 22.289 | No |
| rs215122 | 7 | 18295790 | T/C | -0.045824 | 0.009892 | 0.050972 | 0.020133 | 0.028120 | 0.018809 | 0.003291 | 0.017947 | 0.027667 | 0.037794 | -0.036049 | 0.035332 | 21.459 | No |
| rs72831345 | 10 | 63518748 | A/G | -0.065050 | 0.014213 | 0.020475 | 0.029155 | 0.020493 | 0.026747 | -0.011010 | 0.025669 | 0.036484 | 0.054291 | 0.007526 | 0.050413 | 20.947 | No |
| rs607562 | 11 | 100624538 | G/T | 0.055013 | 0.011791 | -0.018344 | 0.023850 | -0.006562 | 0.021864 | 0.012453 | 0.021518 | -0.018698 | 0.045209 | -0.002709 | 0.041262 | 21.769 | No |
| rs2728553 | 12 | 20217448 | G/T | 0.067365 | 0.012689 | -0.032311 | 0.025813 | -0.054058 | 0.023594 | 0.032234 | 0.023078 | -0.042407 | 0.049372 | -0.020827 | 0.044807 | 28.185 | No |
| rs7302981 | 12 | 50537815 | G/A | -0.053566 | 0.010284 | 0.022684 | 0.020751 | 0.028680 | 0.019396 | -0.031033 | 0.018594 | -0.003381 | 0.039407 | 0.042237 | 0.036866 | 27.130 | No |
| rs7497304 | 15 | 91429176 | T/G | 0.054265 | 0.010530 | -0.049505 | 0.021507 | 0.010984 | 0.020326 | -0.044202 | 0.019099 | 0.087246 | 0.041088 | -0.007070 | 0.038152 | 26.557 | No |
| rs236720 | 20 | 57702611 | A/C | -0.072719 | 0.015224 | -0.000304 | 0.031068 | 0.055620 | 0.029076 | -0.001570 | 0.027553 | 0.062528 | 0.059530 | -0.052148 | 0.055987 | 22.816 | No |

**Table S195:** Diastolic blood pressure → Cognitive performance (10 SNPs, 0 at the stricter selection threshold)

| | | | | Exposure | | | | | | Outcome | | | | | | | |
|---|---|---|---|---|---|---|---|---|---|---|---|---|---|---|---|---|---|
| SNP | Chr | Position (bp) | EA/OA | $\hat{\gamma}_o$ | SE | $\hat{\gamma}_f$ | SE | $\hat{\gamma}_m$ | SE | $\hat{\beta}_o$ | SE | $\hat{\beta}_f$ | SE | $\hat{\beta}_m$ | SE | $F$ | Strict |
| rs28797622 | 1 | 197039800 | G/T | -0.051821 | 0.011147 | 0.029309 | 0.022967 | 0.052751 | 0.020955 | -0.021191 | 0.017479 | -0.023505 | 0.035423 | 0.076977 | 0.032716 | 21.612 | No |
| rs115821013 | 4 | 154033069 | A/G | -0.135220 | 0.026996 | 0.142983 | 0.054184 | 0.120903 | 0.051079 | -0.005298 | 0.042709 | -0.155370 | 0.085379 | 0.141416 | 0.079875 | 25.089 | No |
| rs142639572 | 6 | 127171051 | C/T | 0.049024 | 0.010384 | -0.040127 | 0.021122 | 0.005133 | 0.019250 | -0.003602 | 0.016078 | 0.014990 | 0.032359 | -0.002014 | 0.029823 | 22.289 | No |
| rs215122 | 7 | 18295790 | T/C | -0.045824 | 0.009892 | 0.050972 | 0.020133 | 0.028120 | 0.018809 | -0.021613 | 0.015342 | -0.021462 | 0.030662 | 0.060670 | 0.028890 | 21.459 | No |
| rs72831345 | 10 | 63518748 | A/G | -0.065050 | 0.014213 | 0.020475 | 0.029155 | 0.020493 | 0.026747 | 0.021876 | 0.022177 | -0.046439 | 0.043942 | 0.019539 | 0.039657 | 20.947 | No |
| rs607562 | 11 | 100624538 | G/T | 0.055013 | 0.011791 | -0.018344 | 0.023850 | -0.006562 | 0.021864 | -0.018528 | 0.018499 | 0.040826 | 0.036496 | -0.016639 | 0.033471 | 21.769 | No |
| rs2728553 | 12 | 20217448 | G/T | 0.067365 | 0.012689 | -0.032311 | 0.025813 | -0.054058 | 0.023594 | 0.007399 | 0.019825 | 0.019755 | 0.039856 | -0.048441 | 0.036818 | 28.185 | No |
| rs7302981 | 12 | 50537815 | G/A | -0.053566 | 0.010284 | 0.022684 | 0.020751 | 0.028680 | 0.019396 | 0.001821 | 0.016101 | 0.020923 | 0.031629 | -0.019320 | 0.029720 | 27.130 | No |
| rs7497304 | 15 | 91429176 | T/G | 0.054265 | 0.010530 | -0.049505 | 0.021507 | 0.010984 | 0.020326 | 0.013192 | 0.016429 | 0.046328 | 0.032878 | -0.060509 | 0.031422 | 26.557 | No |
| rs236720 | 20 | 57702611 | A/C | -0.072719 | 0.015224 | -0.000304 | 0.031068 | 0.055620 | 0.029076 | 0.008415 | 0.023717 | 0.062578 | 0.047691 | -0.053493 | 0.044484 | 22.816 | No |

**Table S196:** Diastolic blood pressure → Depressive symptoms (10 SNPs, 0 at the stricter selection threshold)

| | | | | Exposure | | | | | | Outcome | | | | | | | |
|---|---|---|---|---|---|---|---|---|---|---|---|---|---|---|---|---|---|
| SNP | Chr | Position (bp) | EA/OA | $\hat{\gamma}_o$ | SE | $\hat{\gamma}_f$ | SE | $\hat{\gamma}_m$ | SE | $\hat{\beta}_o$ | SE | $\hat{\beta}_f$ | SE | $\hat{\beta}_m$ | SE | $F$ | Strict |
| rs28797622 | 1 | 197039800 | G/T | -0.051821 | 0.011147 | 0.029309 | 0.022967 | 0.052751 | 0.020955 | 0.014951 | 0.011637 | -0.014773 | 0.023675 | -0.010388 | 0.021529 | 21.612 | No |
| rs115821013 | 4 | 154033069 | A/G | -0.135220 | 0.026996 | 0.142983 | 0.054184 | 0.120903 | 0.051079 | 0.024018 | 0.027995 | -0.070487 | 0.055569 | 0.010417 | 0.052318 | 25.089 | No |
| rs142639572 | 6 | 127171051 | C/T | 0.049024 | 0.010384 | -0.040127 | 0.021122 | 0.005133 | 0.019250 | 0.009674 | 0.010829 | -0.070064 | 0.021720 | 0.043683 | 0.019707 | 22.289 | No |
| rs215122 | 7 | 18295790 | T/C | -0.045824 | 0.009892 | 0.050972 | 0.020133 | 0.028120 | 0.018809 | -0.001803 | 0.010268 | 0.003671 | 0.020617 | -0.007168 | 0.019223 | 21.459 | No |
| rs72831345 | 10 | 63518748 | A/G | -0.065050 | 0.014213 | 0.020475 | 0.029155 | 0.020493 | 0.026747 | -0.013805 | 0.014769 | 0.009196 | 0.029960 | 0.026417 | 0.027472 | 20.947 | No |
| rs607562 | 11 | 100624538 | G/T | 0.055013 | 0.011791 | -0.018344 | 0.023850 | -0.006562 | 0.021864 | 0.015162 | 0.012301 | -0.040748 | 0.024530 | 0.010033 | 0.022443 | 21.769 | No |
| rs2728553 | 12 | 20217448 | G/T | 0.067365 | 0.012689 | -0.032311 | 0.025813 | -0.054058 | 0.023594 | -0.007287 | 0.013207 | -0.002440 | 0.026418 | 0.010722 | 0.024112 | 28.185 | No |
| rs7302981 | 12 | 50537815 | G/A | -0.053566 | 0.010284 | 0.022684 | 0.020751 | 0.028680 | 0.019396 | -0.002249 | 0.010640 | -0.008952 | 0.021264 | 0.012524 | 0.019823 | 27.130 | No |
| rs7497304 | 15 | 91429176 | T/G | 0.054265 | 0.010530 | -0.049505 | 0.021507 | 0.010984 | 0.020326 | 0.000379 | 0.010876 | -0.019290 | 0.022033 | 0.010709 | 0.020748 | 26.557 | No |
| rs236720 | 20 | 57702611 | A/C | -0.072719 | 0.015224 | -0.000304 | 0.031068 | 0.055620 | 0.029076 | -0.014666 | 0.015813 | 0.023350 | 0.031928 | 0.019617 | 0.029812 | 22.816 | No |

**Table S197:** Diastolic blood pressure → Drinks per week (10 SNPs, 0 at the stricter selection threshold)

| | | | | Exposure | | | | | | Outcome | | | | | | | |
|---|---|---|---|---|---|---|---|---|---|---|---|---|---|---|---|---|---|
| SNP | Chr | Position (bp) | EA/OA | $\hat{\gamma}_o$ | SE | $\hat{\gamma}_f$ | SE | $\hat{\gamma}_m$ | SE | $\hat{\beta}_o$ | SE | $\hat{\beta}_f$ | SE | $\hat{\beta}_m$ | SE | $F$ | Strict |
| rs28797622 | 1 | 197039800 | G/T | -0.051821 | 0.011147 | 0.029309 | 0.022967 | 0.052751 | 0.020955 | -0.012065 | 0.019751 | 0.000292 | 0.039958 | 0.013579 | 0.036481 | 21.612 | No |
| rs115821013 | 4 | 154033069 | A/G | -0.135220 | 0.026996 | 0.142983 | 0.054184 | 0.120903 | 0.051079 | 0.097492 | 0.048119 | -0.022357 | 0.096063 | -0.152576 | 0.090535 | 25.089 | No |
| rs142639572 | 6 | 127171051 | C/T | 0.049024 | 0.010384 | -0.040127 | 0.021122 | 0.005133 | 0.019250 | -0.011125 | 0.018426 | 0.045036 | 0.037469 | -0.016131 | 0.034029 | 22.289 | No |
| rs215122 | 7 | 18295790 | T/C | -0.045824 | 0.009892 | 0.050972 | 0.020133 | 0.028120 | 0.018809 | -0.032959 | 0.017335 | 0.033407 | 0.035095 | 0.038764 | 0.033072 | 21.459 | No |
| rs72831345 | 10 | 63518748 | A/G | -0.065050 | 0.014213 | 0.020475 | 0.029155 | 0.020493 | 0.026747 | 0.080320 | 0.025110 | -0.096945 | 0.051462 | -0.048382 | 0.046928 | 20.947 | No |
| rs607562 | 11 | 100624538 | G/T | 0.055013 | 0.011791 | -0.018344 | 0.023850 | -0.006562 | 0.021864 | 0.019071 | 0.020787 | -0.020768 | 0.041658 | -0.019144 | 0.038223 | 21.769 | No |
| rs2728553 | 12 | 20217448 | G/T | 0.067365 | 0.012689 | -0.032311 | 0.025813 | -0.054058 | 0.023594 | 0.020636 | 0.022612 | -0.033357 | 0.045819 | -0.004372 | 0.042057 | 28.185 | No |
| rs7302981 | 12 | 50537815 | G/A | -0.053566 | 0.010284 | 0.022684 | 0.020751 | 0.028680 | 0.019396 | 0.008872 | 0.018033 | -0.022160 | 0.036555 | -0.004679 | 0.034207 | 27.130 | No |
| rs7497304 | 15 | 91429176 | T/G | 0.054265 | 0.010530 | -0.049505 | 0.021507 | 0.010984 | 0.020326 | -0.003426 | 0.018479 | 0.003929 | 0.038130 | -0.000772 | 0.036093 | 26.557 | No |
| rs236720 | 20 | 57702611 | A/C | -0.072719 | 0.015224 | -0.000304 | 0.031068 | 0.055620 | 0.029076 | -0.013236 | 0.027156 | 0.047690 | 0.054645 | -0.012581 | 0.050790 | 22.816 | No |

**Table S198:** Diastolic blood pressure → Eczema (10 SNPs, 0 at the stricter selection threshold)

| | | | | Exposure | | | | | | Outcome | | | | | | | |
|---|---|---|---|---|---|---|---|---|---|---|---|---|---|---|---|---|---|
| SNP | Chr | Position (bp) | EA/OA | $\hat{\gamma}_o$ | SE | $\hat{\gamma}_f$ | SE | $\hat{\gamma}_m$ | SE | $\hat{\beta}_o$ | SE | $\hat{\beta}_f$ | SE | $\hat{\beta}_m$ | SE | $F$ | Strict |
| rs28797622 | 1 | 197039800 | G/T | -0.051821 | 0.011147 | 0.029309 | 0.022967 | 0.052751 | 0.020955 | -0.001214 | 0.002079 | 0.001129 | 0.004204 | 0.000898 | 0.003813 | 21.612 | No |
| rs115821013 | 4 | 154033069 | A/G | -0.135220 | 0.026996 | 0.142983 | 0.054184 | 0.120903 | 0.051079 | 0.004516 | 0.005005 | 0.001608 | 0.009974 | -0.008391 | 0.009379 | 25.089 | No |
| rs142639572 | 6 | 127171051 | C/T | 0.049024 | 0.010384 | -0.040127 | 0.021122 | 0.005133 | 0.019250 | -0.000357 | 0.001937 | 0.002800 | 0.003868 | -0.002634 | 0.003506 | 22.289 | No |
| rs215122 | 7 | 18295790 | T/C | -0.045824 | 0.009892 | 0.050972 | 0.020133 | 0.028120 | 0.018809 | 0.003340 | 0.001833 | 0.000846 | 0.003690 | -0.008494 | 0.003438 | 21.459 | No |
| rs72831345 | 10 | 63518748 | A/G | -0.065050 | 0.014213 | 0.020475 | 0.029155 | 0.020493 | 0.026747 | -0.000577 | 0.002636 | 0.011245 | 0.005379 | -0.010188 | 0.004930 | 20.947 | No |
| rs607562 | 11 | 100624538 | G/T | 0.055013 | 0.011791 | -0.018344 | 0.023850 | -0.006562 | 0.021864 | -0.002798 | 0.002200 | 0.006325 | 0.004380 | -0.001508 | 0.004007 | 21.769 | No |
| rs2728553 | 12 | 20217448 | G/T | 0.067365 | 0.012689 | -0.032311 | 0.025813 | -0.054058 | 0.023594 | 0.004218 | 0.002363 | -0.007408 | 0.004724 | 0.000388 | 0.004296 | 28.185 | No |
| rs7302981 | 12 | 50537815 | G/A | -0.053566 | 0.010284 | 0.022684 | 0.020751 | 0.028680 | 0.019396 | 0.000402 | 0.001901 | -0.004125 | 0.003811 | 0.003138 | 0.003558 | 27.130 | No |
| rs7497304 | 15 | 91429176 | T/G | 0.054265 | 0.010530 | -0.049505 | 0.021507 | 0.010984 | 0.020326 | -0.000863 | 0.001946 | -0.000728 | 0.003931 | 0.002350 | 0.003706 | 26.557 | No |
| rs236720 | 20 | 57702611 | A/C | -0.072719 | 0.015224 | -0.000304 | 0.031068 | 0.055620 | 0.029076 | -0.000888 | 0.002807 | 0.003332 | 0.005691 | -0.001900 | 0.005298 | 22.816 | No |

**Table S199:** Diastolic blood pressure → Educational attainment (10 SNPs, 0 at the stricter selection threshold)

| | | | | Exposure | | | | | | Outcome | | | | | | | |
|---|---|---|---|---|---|---|---|---|---|---|---|---|---|---|---|---|---|
| SNP | Chr | Position (bp) | EA/OA | $\hat{\gamma}_o$ | SE | $\hat{\gamma}_f$ | SE | $\hat{\gamma}_m$ | SE | $\hat{\beta}_o$ | SE | $\hat{\beta}_f$ | SE | $\hat{\beta}_m$ | SE | $F$ | Strict |
| rs28797622 | 1 | 197039800 | G/T | -0.051821 | 0.011147 | 0.029309 | 0.022967 | 0.052751 | 0.020955 | -0.004312 | 0.010149 | 0.020418 | 0.020720 | -0.003962 | 0.018964 | 21.612 | No |
| rs115821013 | 4 | 154033069 | A/G | -0.135220 | 0.026996 | 0.142983 | 0.054184 | 0.120903 | 0.051079 | 0.044505 | 0.024818 | -0.104139 | 0.049100 | 0.018221 | 0.046288 | 25.089 | No |
| rs142639572 | 6 | 127171051 | C/T | 0.049024 | 0.010384 | -0.040127 | 0.021122 | 0.005133 | 0.019250 | 0.024290 | 0.009440 | -0.017281 | 0.019022 | -0.027203 | 0.017386 | 22.289 | No |
| rs215122 | 7 | 18295790 | T/C | -0.045824 | 0.009892 | 0.050972 | 0.020133 | 0.028120 | 0.018809 | -0.000459 | 0.009085 | -0.006375 | 0.018209 | 0.006311 | 0.017047 | 21.459 | No |
| rs72831345 | 10 | 63518748 | A/G | -0.065050 | 0.014213 | 0.020475 | 0.029155 | 0.020493 | 0.026747 | 0.010796 | 0.013018 | 0.018663 | 0.026386 | -0.025578 | 0.024278 | 20.947 | No |
| rs607562 | 11 | 100624538 | G/T | 0.055013 | 0.011791 | -0.018344 | 0.023850 | -0.006562 | 0.021864 | -0.006410 | 0.010762 | 0.014289 | 0.021496 | -0.014110 | 0.019742 | 21.769 | No |
| rs2728553 | 12 | 20217448 | G/T | 0.067365 | 0.012689 | -0.032311 | 0.025813 | -0.054058 | 0.023594 | 0.002075 | 0.011590 | 0.000340 | 0.023294 | -0.004911 | 0.021341 | 28.185 | No |
| rs7302981 | 12 | 50537815 | G/A | -0.053566 | 0.010284 | 0.022684 | 0.020751 | 0.028680 | 0.019396 | 0.001431 | 0.009456 | 0.006281 | 0.018789 | -0.007533 | 0.017600 | 27.130 | No |
| rs7497304 | 15 | 91429176 | T/G | 0.054265 | 0.010530 | -0.049505 | 0.021507 | 0.010984 | 0.020326 | -0.009356 | 0.009704 | 0.030459 | 0.019474 | -0.019494 | 0.018439 | 26.557 | No |
| rs236720 | 20 | 57702611 | A/C | -0.072719 | 0.015224 | -0.000304 | 0.031068 | 0.055620 | 0.029076 | 0.012371 | 0.013988 | 0.015358 | 0.028073 | -0.030124 | 0.026314 | 22.816 | No |

**Table S200:** Diastolic blood pressure $\rightarrow$ Ever smoked (10 SNPs, 0 at the stricter selection threshold)

| | | | | Exposure | | | | | | Outcome | | | | | | | |
|---|---|---|---|---|---|---|---|---|---|---|---|---|---|---|---|---|---|
| SNP | Chr | Position (bp) | EA/OA | $\hat{\gamma}_o$ | SE | $\hat{\gamma}_f$ | SE | $\hat{\gamma}_m$ | SE | $\hat{\beta}_o$ | SE | $\hat{\beta}_f$ | SE | $\hat{\beta}_m$ | SE | $F$ | Strict |
| rs28797622 | 1 | 197039800 | G/T | -0.051821 | 0.011147 | 0.029309 | 0.022967 | 0.052751 | 0.020955 | -0.005781 | 0.005490 | 0.004019 | 0.011312 | 0.006750 | 0.010314 | 21.612 | No |
| rs115821013 | 4 | 154033069 | A/G | -0.135220 | 0.026996 | 0.142983 | 0.054184 | 0.120903 | 0.051079 | 0.022434 | 0.013283 | -0.028449 | 0.026698 | -0.020406 | 0.025111 | 25.089 | No |
| rs142639572 | 6 | 127171051 | C/T | 0.049024 | 0.010384 | -0.040127 | 0.021122 | 0.005133 | 0.019250 | -0.005432 | 0.005110 | -0.005618 | 0.010375 | 0.016344 | 0.009444 | 22.289 | No |
| rs215122 | 7 | 18295790 | T/C | -0.045824 | 0.009892 | 0.050972 | 0.020133 | 0.028120 | 0.018809 | -0.008222 | 0.004866 | 0.005970 | 0.009896 | 0.012781 | 0.009241 | 21.459 | No |
| rs72831345 | 10 | 63518748 | A/G | -0.065050 | 0.014213 | 0.020475 | 0.029155 | 0.020493 | 0.026747 | -0.001637 | 0.006996 | -0.018561 | 0.014343 | 0.019826 | 0.013145 | 20.947 | No |
| rs607562 | 11 | 100624538 | G/T | 0.055013 | 0.011791 | -0.018344 | 0.023850 | -0.006562 | 0.021864 | 0.002580 | 0.005809 | 0.011716 | 0.011749 | -0.013260 | 0.010766 | 21.769 | No |
| rs2728553 | 12 | 20217448 | G/T | 0.067365 | 0.012689 | -0.032311 | 0.025813 | -0.054058 | 0.023594 | -0.003667 | 0.006253 | 0.004160 | 0.012692 | 0.003368 | 0.011589 | 28.185 | No |
| rs7302981 | 12 | 50537815 | G/A | -0.053566 | 0.010284 | 0.022684 | 0.020751 | 0.028680 | 0.019396 | 0.000937 | 0.005055 | -0.004696 | 0.010215 | 0.002352 | 0.009543 | 27.130 | No |
| rs7497304 | 15 | 91429176 | T/G | 0.054265 | 0.010530 | -0.049505 | 0.021507 | 0.010984 | 0.020326 | -0.001276 | 0.005176 | -0.005234 | 0.010562 | -0.001628 | 0.009972 | 26.557 | No |
| rs236720 | 20 | 57702611 | A/C | -0.072719 | 0.015224 | -0.000304 | 0.031068 | 0.055620 | 0.029076 | 0.005983 | 0.007489 | -0.014959 | 0.015282 | -0.002447 | 0.014286 | 22.816 | No |

**Table S201:** Diastolic blood pressure $\rightarrow$ Ever used cannabis (10 SNPs, 0 at the stricter selection threshold)

| | | | | Exposure | | | | | | Outcome | | | | | | | |
|---|---|---|---|---|---|---|---|---|---|---|---|---|---|---|---|---|---|
| SNP | Chr | Position (bp) | EA/OA | $\hat{\gamma}_o$ | SE | $\hat{\gamma}_f$ | SE | $\hat{\gamma}_m$ | SE | $\hat{\beta}_o$ | SE | $\hat{\beta}_f$ | SE | $\hat{\beta}_m$ | SE | $F$ | Strict |
| rs28797622 | 1 | 197039800 | G/T | -0.051821 | 0.011147 | 0.029309 | 0.022967 | 0.052751 | 0.020955 | -0.007030 | 0.007696 | 0.008635 | 0.015651 | 0.012997 | 0.014309 | 21.612 | No |
| rs115821013 | 4 | 154033069 | A/G | -0.135220 | 0.026996 | 0.142983 | 0.054184 | 0.120903 | 0.051079 | 0.033109 | 0.018769 | -0.033120 | 0.037580 | -0.026711 | 0.035429 | 25.089 | No |
| rs142639572 | 6 | 127171051 | C/T | 0.049024 | 0.010384 | -0.040127 | 0.021122 | 0.005133 | 0.019250 | -0.001123 | 0.007183 | 0.007926 | 0.014669 | -0.003662 | 0.013333 | 22.289 | No |
| rs215122 | 7 | 18295790 | T/C | -0.045824 | 0.009892 | 0.050972 | 0.020133 | 0.028120 | 0.018809 | -0.008165 | 0.006760 | 0.004189 | 0.013752 | 0.006030 | 0.012964 | 21.459 | No |
| rs72831345 | 10 | 63518748 | A/G | -0.065050 | 0.014213 | 0.020475 | 0.029155 | 0.020493 | 0.026747 | 0.002427 | 0.009791 | 0.043143 | 0.020142 | -0.042290 | 0.018377 | 20.947 | No |
| rs607562 | 11 | 100624538 | G/T | 0.055013 | 0.011791 | -0.018344 | 0.023850 | -0.006562 | 0.021864 | 0.005546 | 0.008108 | 0.042902 | 0.016307 | -0.050046 | 0.014964 | 21.769 | No |
| rs2728553 | 12 | 20217448 | G/T | 0.067365 | 0.012689 | -0.032311 | 0.025813 | -0.054058 | 0.023594 | -0.019070 | 0.008818 | 0.032346 | 0.017967 | 0.002110 | 0.016509 | 28.185 | No |
| rs7302981 | 12 | 50537815 | G/A | -0.053566 | 0.010284 | 0.022684 | 0.020751 | 0.028680 | 0.019396 | 0.015307 | 0.007037 | -0.013469 | 0.014306 | -0.017994 | 0.013394 | 27.130 | No |
| rs7497304 | 15 | 91429176 | T/G | 0.054265 | 0.010530 | -0.049505 | 0.021507 | 0.010984 | 0.020326 | 0.008142 | 0.007214 | -0.002418 | 0.014954 | -0.023502 | 0.014167 | 26.557 | No |
| rs236720 | 20 | 57702611 | A/C | -0.072719 | 0.015224 | -0.000304 | 0.031068 | 0.055620 | 0.029076 | 0.022824 | 0.010590 | -0.014780 | 0.021391 | -0.028089 | 0.019890 | 22.816 | No |

**Table S202:** Diastolic blood pressure $\rightarrow$ $\text{FEV}_1$ (10 SNPs, 0 at the stricter selection threshold)

| | | | | Exposure | | | | | | Outcome | | | | | | | |
|---|---|---|---|---|---|---|---|---|---|---|---|---|---|---|---|---|---|
| SNP | Chr | Position (bp) | EA/OA | $\hat{\gamma}_o$ | SE | $\hat{\gamma}_f$ | SE | $\hat{\gamma}_m$ | SE | $\hat{\beta}_o$ | SE | $\hat{\beta}_f$ | SE | $\hat{\beta}_m$ | SE | $F$ | Strict |
| rs28797622 | 1 | 197039800 | G/T | -0.051821 | 0.011147 | 0.029309 | 0.022967 | 0.052751 | 0.020955 | -0.009202 | 0.010365 | -0.011866 | 0.021179 | 0.026463 | 0.019288 | 21.612 | No |
| rs115821013 | 4 | 154033069 | A/G | -0.135220 | 0.026996 | 0.142983 | 0.054184 | 0.120903 | 0.051079 | -0.016354 | 0.025121 | -0.010927 | 0.049906 | 0.044954 | 0.046951 | 25.089 | No |
| rs142639572 | 6 | 127171051 | C/T | 0.049024 | 0.010384 | -0.040127 | 0.021122 | 0.005133 | 0.019250 | -0.007564 | 0.009662 | -0.002655 | 0.019434 | 0.005952 | 0.017698 | 22.289 | No |
| rs215122 | 7 | 18295790 | T/C | -0.045824 | 0.009892 | 0.050972 | 0.020133 | 0.028120 | 0.018809 | -0.003257 | 0.009194 | -0.006617 | 0.018444 | 0.006426 | 0.017238 | 21.459 | No |
| rs72831345 | 10 | 63518748 | A/G | -0.065050 | 0.014213 | 0.020475 | 0.029155 | 0.020493 | 0.026747 | 0.005726 | 0.013199 | 0.044063 | 0.026880 | -0.042279 | 0.024668 | 20.947 | No |
| rs607562 | 11 | 100624538 | G/T | 0.055013 | 0.011791 | -0.018344 | 0.023850 | -0.006562 | 0.021864 | -0.011838 | 0.010971 | -0.009773 | 0.021952 | 0.014194 | 0.020109 | 21.769 | No |
| rs2728553 | 12 | 20217448 | G/T | 0.067365 | 0.012689 | -0.032311 | 0.025813 | -0.054058 | 0.023594 | -0.016139 | 0.011808 | -0.000031 | 0.023696 | 0.022181 | 0.021601 | 28.185 | No |
| rs7302981 | 12 | 50537815 | G/A | -0.053566 | 0.010284 | 0.022684 | 0.020751 | 0.028680 | 0.019396 | 0.011159 | 0.009560 | 0.024067 | 0.019133 | -0.031126 | 0.017888 | 27.130 | No |
| rs7497304 | 15 | 91429176 | T/G | 0.054265 | 0.010530 | -0.049505 | 0.021507 | 0.010984 | 0.020326 | 0.002311 | 0.009764 | 0.019294 | 0.019739 | -0.014839 | 0.018661 | 26.557 | No |
| rs236720 | 20 | 57702611 | A/C | -0.072719 | 0.015224 | -0.000304 | 0.031068 | 0.055620 | 0.029076 | 0.018058 | 0.014145 | 0.002369 | 0.028559 | -0.030266 | 0.026677 | 22.816 | No |

**Table S203:** Diastolic blood pressure $\rightarrow$ Hay fever (10 SNPs, 0 at the stricter selection threshold)

| | | | | Exposure | | | | | | Outcome | | | | | | | |
|---|---|---|---|---|---|---|---|---|---|---|---|---|---|---|---|---|---|
| SNP | Chr | Position (bp) | EA/OA | $\hat{\gamma}_o$ | SE | $\hat{\gamma}_f$ | SE | $\hat{\gamma}_m$ | SE | $\hat{\beta}_o$ | SE | $\hat{\beta}_f$ | SE | $\hat{\beta}_m$ | SE | $F$ | Strict |
| rs28797622 | 1 | 197039800 | G/T | -0.051821 | 0.011147 | 0.029309 | 0.022967 | 0.052751 | 0.020955 | -0.009269 | 0.004523 | 0.004654 | 0.009392 | 0.008240 | 0.008626 | 21.612 | No |
| rs115821013 | 4 | 154033069 | A/G | -0.135220 | 0.026996 | 0.142983 | 0.054184 | 0.120903 | 0.051079 | -0.000195 | 0.010925 | -0.014257 | 0.021998 | 0.018370 | 0.020775 | 25.089 | No |
| rs142639572 | 6 | 127171051 | C/T | 0.049024 | 0.010384 | -0.040127 | 0.021122 | 0.005133 | 0.019250 | 0.009070 | 0.004204 | -0.028726 | 0.008587 | 0.013849 | 0.007823 | 22.289 | No |
| rs215122 | 7 | 18295790 | T/C | -0.045824 | 0.009892 | 0.050972 | 0.020133 | 0.028120 | 0.018809 | 0.007631 | 0.003988 | -0.028820 | 0.008198 | 0.015295 | 0.007664 | 21.459 | No |
| rs72831345 | 10 | 63518748 | A/G | -0.065050 | 0.014213 | 0.020475 | 0.029155 | 0.020493 | 0.026747 | 0.005337 | 0.005727 | -0.015440 | 0.011847 | 0.004692 | 0.010907 | 20.947 | No |
| rs607562 | 11 | 100624538 | G/T | 0.055013 | 0.011791 | -0.018344 | 0.023850 | -0.006562 | 0.021864 | -0.000740 | 0.004771 | 0.017869 | 0.009731 | -0.021162 | 0.008947 | 21.769 | No |
| rs2728553 | 12 | 20217448 | G/T | 0.067365 | 0.012689 | -0.032311 | 0.025813 | -0.054058 | 0.023594 | 0.006313 | 0.005155 | -0.005074 | 0.010565 | -0.005466 | 0.009675 | 28.185 | No |
| rs7302981 | 12 | 50537815 | G/A | -0.053566 | 0.010284 | 0.022684 | 0.020751 | 0.028680 | 0.019396 | -0.007752 | 0.004151 | -0.001105 | 0.008513 | 0.010945 | 0.007975 | 27.130 | No |
| rs7497304 | 15 | 91429176 | T/G | 0.054265 | 0.010530 | -0.049505 | 0.021507 | 0.010984 | 0.020326 | -0.006835 | 0.004239 | 0.016117 | 0.008758 | -0.006137 | 0.008295 | 26.557 | No |
| rs236720 | 20 | 57702611 | A/C | -0.072719 | 0.015224 | -0.000304 | 0.031068 | 0.055620 | 0.029076 | 0.000604 | 0.006136 | 0.005109 | 0.012652 | -0.005737 | 0.011854 | 22.816 | No |

**Table S204:** Diastolic blood pressure → HDL cholesterol (10 SNPs, 0 at the stricter selection threshold)

| | | | | Exposure | | | | | | Outcome | | | | | | | |
|---|---|---|---|---|---|---|---|---|---|---|---|---|---|---|---|---|---|
| SNP | Chr | Position (bp) | EA/OA | $\hat{\gamma}_o$ | SE | $\hat{\gamma}_f$ | SE | $\hat{\gamma}_m$ | SE | $\hat{\beta}_o$ | SE | $\hat{\beta}_f$ | SE | $\hat{\beta}_m$ | SE | $F$ | Strict |
| rs28797622 | 1 | 197039800 | G/T | -0.051821 | 0.011147 | 0.029309 | 0.022967 | 0.052751 | 0.020955 | -0.004383 | 0.011696 | 0.033961 | 0.024091 | -0.035819 | 0.022020 | 21.612 | No |
| rs115821013 | 4 | 154033069 | A/G | -0.135220 | 0.026996 | 0.142983 | 0.054184 | 0.120903 | 0.051079 | 0.062487 | 0.028477 | -0.112631 | 0.056780 | -0.013894 | 0.053485 | 25.089 | No |
| rs142639572 | 6 | 127171051 | C/T | 0.049024 | 0.010384 | -0.040127 | 0.021122 | 0.005133 | 0.019250 | -0.003132 | 0.010864 | -0.008196 | 0.021999 | 0.020157 | 0.020103 | 22.289 | No |
| rs215122 | 7 | 18295790 | T/C | -0.045824 | 0.009892 | 0.050972 | 0.020133 | 0.028120 | 0.018809 | 0.011762 | 0.010384 | -0.028603 | 0.021035 | 0.017165 | 0.019702 | 21.459 | No |
| rs72831345 | 10 | 63518748 | A/G | -0.065050 | 0.014213 | 0.020475 | 0.029155 | 0.020493 | 0.026747 | 0.008257 | 0.014920 | 0.002499 | 0.030626 | -0.017439 | 0.028094 | 20.947 | No |
| rs607562 | 11 | 100624538 | G/T | 0.055013 | 0.011791 | -0.018344 | 0.023850 | -0.006562 | 0.021864 | -0.004613 | 0.012341 | -0.028859 | 0.025078 | 0.034909 | 0.022921 | 21.769 | No |
| rs2728553 | 12 | 20217448 | G/T | 0.067365 | 0.012689 | -0.032311 | 0.025813 | -0.054058 | 0.023594 | -0.022555 | 0.013310 | 0.036779 | 0.026920 | -0.001576 | 0.024600 | 28.185 | No |
| rs7302981 | 12 | 50537815 | G/A | -0.053566 | 0.010284 | 0.022684 | 0.020751 | 0.028680 | 0.019396 | 0.003052 | 0.010794 | 0.005779 | 0.021751 | 0.006954 | 0.020343 | 27.130 | No |
| rs7497304 | 15 | 91429176 | T/G | 0.054265 | 0.010530 | -0.049505 | 0.021507 | 0.010984 | 0.020326 | 0.009171 | 0.011058 | 0.032402 | 0.022527 | -0.026991 | 0.021323 | 26.557 | No |
| rs236720 | 20 | 57702611 | A/C | -0.072719 | 0.015224 | -0.000304 | 0.031068 | 0.055620 | 0.029076 | 0.027162 | 0.015930 | -0.015617 | 0.032286 | -0.012145 | 0.030370 | 22.816 | No |

**Table S205:** Diastolic blood pressure → Height (10 SNPs, 0 at the stricter selection threshold)

| | | | | Exposure | | | | | | Outcome | | | | | | | |
|---|---|---|---|---|---|---|---|---|---|---|---|---|---|---|---|---|---|
| SNP | Chr | Position (bp) | EA/OA | $\hat{\gamma}_o$ | SE | $\hat{\gamma}_f$ | SE | $\hat{\gamma}_m$ | SE | $\hat{\beta}_o$ | SE | $\hat{\beta}_f$ | SE | $\hat{\beta}_m$ | SE | $F$ | Strict |
| rs28797622 | 1 | 197039800 | G/T | -0.051821 | 0.011147 | 0.029309 | 0.022967 | 0.052751 | 0.020955 | -0.009928 | 0.009125 | -0.004194 | 0.018478 | 0.023858 | 0.016963 | 21.612 | No |
| rs115821013 | 4 | 154033069 | A/G | -0.135220 | 0.026996 | 0.142983 | 0.054184 | 0.120903 | 0.051079 | 0.009072 | 0.022477 | -0.071567 | 0.044107 | 0.052375 | 0.041569 | 25.089 | No |
| rs142639572 | 6 | 127171051 | C/T | 0.049024 | 0.010384 | -0.040127 | 0.021122 | 0.005133 | 0.019250 | 0.006455 | 0.008482 | 0.028102 | 0.016961 | -0.021426 | 0.015549 | 22.289 | No |
| rs215122 | 7 | 18295790 | T/C | -0.045824 | 0.009892 | 0.050972 | 0.020133 | 0.028120 | 0.018809 | 0.001235 | 0.008214 | 0.009887 | 0.016296 | -0.003423 | 0.015304 | 21.459 | No |
| rs72831345 | 10 | 63518748 | A/G | -0.065050 | 0.014213 | 0.020475 | 0.029155 | 0.020493 | 0.026747 | -0.011714 | 0.011755 | 0.012360 | 0.023598 | 0.003438 | 0.021772 | 20.947 | No |
| rs607562 | 11 | 100624538 | G/T | 0.055013 | 0.011791 | -0.018344 | 0.023850 | -0.006562 | 0.021864 | -0.005559 | 0.009702 | 0.007367 | 0.019155 | -0.009314 | 0.017640 | 21.769 | No |
| rs2728553 | 12 | 20217448 | G/T | 0.067365 | 0.012689 | -0.032311 | 0.025813 | -0.054058 | 0.023594 | -0.006686 | 0.010440 | -0.001757 | 0.020779 | 0.011397 | 0.019085 | 28.185 | No |
| rs7302981 | 12 | 50537815 | G/A | -0.053566 | 0.010284 | 0.022684 | 0.020751 | 0.028680 | 0.019396 | -0.007068 | 0.008548 | -0.012460 | 0.016842 | -0.005680 | 0.015797 | 27.130 | No |
| rs7497304 | 15 | 91429176 | T/G | 0.054265 | 0.010530 | -0.049505 | 0.021507 | 0.010984 | 0.020326 | -0.004786 | 0.008783 | 0.005145 | 0.017412 | -0.009767 | 0.016515 | 26.557 | No |
| rs236720 | 20 | 57702611 | A/C | -0.072719 | 0.015224 | -0.000304 | 0.031068 | 0.055620 | 0.029076 | -0.014707 | 0.012648 | 0.046269 | 0.025132 | -0.057257 | 0.023590 | 22.816 | No |

**Table S206:** Diastolic blood pressure $\rightarrow$ Hourly income (10 SNPs, 0 at the stricter selection threshold)

| | | | | Exposure | | | | | | Outcome | | | | | | | |
|---|---|---|---|---|---|---|---|---|---|---|---|---|---|---|---|---|---|
| SNP | Chr | Position (bp) | EA/OA | $\hat{\gamma}_o$ | SE | $\hat{\gamma}_f$ | SE | $\hat{\gamma}_m$ | SE | $\hat{\beta}_o$ | SE | $\hat{\beta}_f$ | SE | $\hat{\beta}_m$ | SE | $F$ | Strict |
| rs28797622 | 1 | 197039800 | G/T | -0.051821 | 0.011147 | 0.029309 | 0.022967 | 0.052751 | 0.020955 | -0.012944 | 0.013439 | -0.028979 | 0.025302 | 0.067940 | 0.022735 | 21.612 | No |
| rs115821013 | 4 | 154033069 | A/G | -0.135220 | 0.026996 | 0.142983 | 0.054184 | 0.120903 | 0.051079 | 0.009431 | 0.033052 | 0.004344 | 0.059381 | -0.004942 | 0.055721 | 25.089 | No |
| rs142639572 | 6 | 127171051 | C/T | 0.049024 | 0.010384 | -0.040127 | 0.021122 | 0.005133 | 0.019250 | 0.025316 | 0.012593 | -0.027010 | 0.023347 | -0.024499 | 0.020853 | 22.289 | No |
| rs215122 | 7 | 18295790 | T/C | -0.045824 | 0.009892 | 0.050972 | 0.020133 | 0.028120 | 0.018809 | 0.010699 | 0.011915 | 0.004457 | 0.022112 | -0.029173 | 0.020385 | 21.459 | No |
| rs72831345 | 10 | 63518748 | A/G | -0.065050 | 0.014213 | 0.020475 | 0.029155 | 0.020493 | 0.026747 | 0.008124 | 0.017155 | 0.032559 | 0.032020 | -0.038299 | 0.028984 | 20.947 | No |
| rs607562 | 11 | 100624538 | G/T | 0.055013 | 0.011791 | -0.018344 | 0.023850 | -0.006562 | 0.021864 | 0.015271 | 0.014227 | -0.014827 | 0.026228 | -0.022497 | 0.023612 | 21.769 | No |
| rs2728553 | 12 | 20217448 | G/T | 0.067365 | 0.012689 | -0.032311 | 0.025813 | -0.054058 | 0.023594 | -0.011569 | 0.015347 | -0.015836 | 0.028425 | 0.043465 | 0.025654 | 28.185 | No |
| rs7302981 | 12 | 50537815 | G/A | -0.053566 | 0.010284 | 0.022684 | 0.020751 | 0.028680 | 0.019396 | -0.006642 | 0.012361 | 0.012385 | 0.022891 | 0.007426 | 0.021075 | 27.130 | No |
| rs7497304 | 15 | 91429176 | T/G | 0.054265 | 0.010530 | -0.049505 | 0.021507 | 0.010984 | 0.020326 | 0.001899 | 0.012700 | 0.019226 | 0.023560 | -0.030289 | 0.022016 | 26.557 | No |
| rs236720 | 20 | 57702611 | A/C | -0.072719 | 0.015224 | -0.000304 | 0.031068 | 0.055620 | 0.029076 | 0.001977 | 0.018390 | 0.031893 | 0.034079 | -0.027824 | 0.031438 | 22.816 | No |

**Table S207:** Diastolic blood pressure $\rightarrow$ Household income (10 SNPs, 0 at the stricter selection threshold)

| | | | | Exposure | | | | | | Outcome | | | | | | | |
|---|---|---|---|---|---|---|---|---|---|---|---|---|---|---|---|---|---|
| SNP | Chr | Position (bp) | EA/OA | $\hat{\gamma}_o$ | SE | $\hat{\gamma}_f$ | SE | $\hat{\gamma}_m$ | SE | $\hat{\beta}_o$ | SE | $\hat{\beta}_f$ | SE | $\hat{\beta}_m$ | SE | $F$ | Strict |
| rs28797622 | 1 | 197039800 | G/T | -0.051821 | 0.011147 | 0.029309 | 0.022967 | 0.052751 | 0.020955 | 0.007538 | 0.010927 | -0.014714 | 0.022042 | 0.001320 | 0.020038 | 21.612 | No |
| rs115821013 | 4 | 154033069 | A/G | -0.135220 | 0.026996 | 0.142983 | 0.054184 | 0.120903 | 0.051079 | 0.005881 | 0.026530 | -0.017495 | 0.051776 | -0.002066 | 0.048576 | 25.089 | No |
| rs142639572 | 6 | 127171051 | C/T | 0.049024 | 0.010384 | -0.040127 | 0.021122 | 0.005133 | 0.019250 | 0.010777 | 0.010197 | 0.001434 | 0.020184 | -0.015886 | 0.018291 | 22.289 | No |
| rs215122 | 7 | 18295790 | T/C | -0.045824 | 0.009892 | 0.050972 | 0.020133 | 0.028120 | 0.018809 | -0.011576 | 0.009684 | 0.034601 | 0.019221 | -0.002664 | 0.017926 | 21.459 | No |
| rs72831345 | 10 | 63518748 | A/G | -0.065050 | 0.014213 | 0.020475 | 0.029155 | 0.020493 | 0.026747 | 0.033998 | 0.013932 | -0.035088 | 0.027861 | -0.029919 | 0.025467 | 20.947 | No |
| rs607562 | 11 | 100624538 | G/T | 0.055013 | 0.011791 | -0.018344 | 0.023850 | -0.006562 | 0.021864 | 0.000513 | 0.011565 | 0.016874 | 0.022778 | -0.027901 | 0.020822 | 21.769 | No |
| rs2728553 | 12 | 20217448 | G/T | 0.067365 | 0.012689 | -0.032311 | 0.025813 | -0.054058 | 0.023594 | -0.017238 | 0.012447 | 0.010700 | 0.024744 | 0.025174 | 0.022542 | 28.185 | No |
| rs7302981 | 12 | 50537815 | G/A | -0.053566 | 0.010284 | 0.022684 | 0.020751 | 0.028680 | 0.019396 | 0.021373 | 0.010055 | -0.005032 | 0.019860 | -0.025595 | 0.018513 | 27.130 | No |
| rs7497304 | 15 | 91429176 | T/G | 0.054265 | 0.010530 | -0.049505 | 0.021507 | 0.010984 | 0.020326 | -0.011163 | 0.010355 | 0.008056 | 0.020552 | -0.001978 | 0.019328 | 26.557 | No |
| rs236720 | 20 | 57702611 | A/C | -0.072719 | 0.015224 | -0.000304 | 0.031068 | 0.055620 | 0.029076 | 0.006205 | 0.014995 | 0.031882 | 0.029628 | -0.034504 | 0.027640 | 22.816 | No |

**Table S208:** Diastolic blood pressure → Migraine (10 SNPs, 0 at the stricter selection threshold)

| | | | | Exposure | | | | | | Outcome | | | | | | | |
|---|---|---|---|---|---|---|---|---|---|---|---|---|---|---|---|---|---|
| SNP | Chr | Position (bp) | EA/OA | $\hat{\gamma}_o$ | SE | $\hat{\gamma}_f$ | SE | $\hat{\gamma}_m$ | SE | $\hat{\beta}_o$ | SE | $\hat{\beta}_f$ | SE | $\hat{\beta}_m$ | SE | $F$ | Strict |
| rs28797622 | 1 | 197039800 | G/T | -0.051821 | 0.011147 | 0.029309 | 0.022967 | 0.052751 | 0.020955 | 0.000652 | 0.003588 | 0.000613 | 0.007314 | -0.003560 | 0.006664 | 21.612 | No |
| rs115821013 | 4 | 154033069 | A/G | -0.135220 | 0.026996 | 0.142983 | 0.054184 | 0.120903 | 0.051079 | 0.002074 | 0.008626 | -0.022742 | 0.017073 | 0.017737 | 0.016158 | 25.089 | No |
| rs142639572 | 6 | 127171051 | C/T | 0.049024 | 0.010384 | -0.040127 | 0.021122 | 0.005133 | 0.019250 | 0.005372 | 0.003347 | -0.009079 | 0.006702 | -0.002987 | 0.006092 | 22.289 | No |
| rs215122 | 7 | 18295790 | T/C | -0.045824 | 0.009892 | 0.050972 | 0.020133 | 0.028120 | 0.018809 | -0.000190 | 0.003168 | -0.010039 | 0.006387 | 0.010828 | 0.005951 | 21.459 | No |
| rs72831345 | 10 | 63518748 | A/G | -0.065050 | 0.014213 | 0.020475 | 0.029155 | 0.020493 | 0.026747 | 0.000976 | 0.004559 | 0.010405 | 0.009241 | -0.013900 | 0.008457 | 20.947 | No |
| rs607562 | 11 | 100624538 | G/T | 0.055013 | 0.011791 | -0.018344 | 0.023850 | -0.006562 | 0.021864 | 0.002815 | 0.003799 | -0.001761 | 0.007563 | -0.005472 | 0.006916 | 21.769 | No |
| rs2728553 | 12 | 20217448 | G/T | 0.067365 | 0.012689 | -0.032311 | 0.025813 | -0.054058 | 0.023594 | 0.003658 | 0.004079 | 0.004701 | 0.008212 | -0.010078 | 0.007486 | 28.185 | No |
| rs7302981 | 12 | 50537815 | G/A | -0.053566 | 0.010284 | 0.022684 | 0.020751 | 0.028680 | 0.019396 | -0.000662 | 0.003287 | -0.001088 | 0.006555 | 0.001921 | 0.006116 | 27.130 | No |
| rs7497304 | 15 | 91429176 | T/G | 0.054265 | 0.010530 | -0.049505 | 0.021507 | 0.010984 | 0.020326 | -0.001324 | 0.003362 | 0.005516 | 0.006811 | -0.002543 | 0.006435 | 26.557 | No |
| rs236720 | 20 | 57702611 | A/C | -0.072719 | 0.015224 | -0.000304 | 0.031068 | 0.055620 | 0.029076 | -0.005726 | 0.004864 | 0.007248 | 0.009818 | 0.001338 | 0.009177 | 22.816 | No |

**Table S209:** Diastolic blood pressure → Morningness (10 SNPs, 0 at the stricter selection threshold)

| | | | | Exposure | | | | | | Outcome | | | | | | | |
|---|---|---|---|---|---|---|---|---|---|---|---|---|---|---|---|---|---|
| SNP | Chr | Position (bp) | EA/OA | $\hat{\gamma}_o$ | SE | $\hat{\gamma}_f$ | SE | $\hat{\gamma}_m$ | SE | $\hat{\beta}_o$ | SE | $\hat{\beta}_f$ | SE | $\hat{\beta}_m$ | SE | $F$ | Strict |
| rs28797622 | 1 | 197039800 | G/T | -0.051821 | 0.011147 | 0.029309 | 0.022967 | 0.052751 | 0.020955 | -0.007990 | 0.011270 | 0.063288 | 0.022969 | -0.055837 | 0.020920 | 21.612 | No |
| rs115821013 | 4 | 154033069 | A/G | -0.135220 | 0.026996 | 0.142983 | 0.054184 | 0.120903 | 0.051079 | -0.033990 | 0.027180 | 0.048532 | 0.054191 | 0.014023 | 0.050935 | 25.089 | No |
| rs142639572 | 6 | 127171051 | C/T | 0.049024 | 0.010384 | -0.040127 | 0.021122 | 0.005133 | 0.019250 | -0.005050 | 0.010496 | -0.023142 | 0.021071 | 0.034696 | 0.019149 | 22.289 | No |
| rs215122 | 7 | 18295790 | T/C | -0.045824 | 0.009892 | 0.050972 | 0.020133 | 0.028120 | 0.018809 | -0.005306 | 0.009960 | 0.006218 | 0.020068 | 0.000288 | 0.018725 | 21.459 | No |
| rs72831345 | 10 | 63518748 | A/G | -0.065050 | 0.014213 | 0.020475 | 0.029155 | 0.020493 | 0.026747 | -0.014307 | 0.014346 | 0.029748 | 0.029099 | -0.007755 | 0.026644 | 20.947 | No |
| rs607562 | 11 | 100624538 | G/T | 0.055013 | 0.011791 | -0.018344 | 0.023850 | -0.006562 | 0.021864 | 0.013390 | 0.011916 | 0.005094 | 0.023825 | -0.029139 | 0.021813 | 21.769 | No |
| rs2728553 | 12 | 20217448 | G/T | 0.067365 | 0.012689 | -0.032311 | 0.025813 | -0.054058 | 0.023594 | 0.003443 | 0.012830 | -0.004581 | 0.025781 | -0.004155 | 0.023505 | 28.185 | No |
| rs7302981 | 12 | 50537815 | G/A | -0.053566 | 0.010284 | 0.022684 | 0.020751 | 0.028680 | 0.019396 | -0.005664 | 0.010344 | 0.031997 | 0.020720 | -0.037544 | 0.019347 | 27.130 | No |
| rs7497304 | 15 | 91429176 | T/G | 0.054265 | 0.010530 | -0.049505 | 0.021507 | 0.010984 | 0.020326 | 0.015785 | 0.010577 | -0.026552 | 0.021392 | 0.000826 | 0.020196 | 26.557 | No |
| rs236720 | 20 | 57702611 | A/C | -0.072719 | 0.015224 | -0.000304 | 0.031068 | 0.055620 | 0.029076 | -0.007822 | 0.015325 | -0.002287 | 0.030997 | 0.004017 | 0.028972 | 22.816 | No |

**Table S210:** Diastolic blood pressure → Myopia (10 SNPs, 0 at the stricter selection threshold)

| | | | | Exposure | | | | | | Outcome | | | | | | | |
|---|---|---|---|---|---|---|---|---|---|---|---|---|---|---|---|---|---|
| SNP | Chr | Position (bp) | EA/OA | $\hat{\gamma}_o$ | SE | $\hat{\gamma}_f$ | SE | $\hat{\gamma}_m$ | SE | $\hat{\beta}_o$ | SE | $\hat{\beta}_f$ | SE | $\hat{\beta}_m$ | SE | $F$ | Strict |
| rs28797622 | 1 | 197039800 | G/T | -0.051821 | 0.011147 | 0.029309 | 0.022967 | 0.052751 | 0.020955 | 0.006098 | 0.008426 | -0.023783 | 0.015118 | 0.009689 | 0.013449 | 21.612 | No |
| rs115821013 | 4 | 154033069 | A/G | -0.135220 | 0.026996 | 0.142983 | 0.054184 | 0.120903 | 0.051079 | 0.023523 | 0.020260 | -0.084284 | 0.035320 | 0.041633 | 0.033742 | 25.089 | No |
| rs142639572 | 6 | 127171051 | C/T | 0.049024 | 0.010384 | -0.040127 | 0.021122 | 0.005133 | 0.019250 | 0.009887 | 0.007743 | -0.005797 | 0.013927 | -0.015480 | 0.012423 | 22.289 | No |
| rs215122 | 7 | 18295790 | T/C | -0.045824 | 0.009892 | 0.050972 | 0.020133 | 0.028120 | 0.018809 | -0.008315 | 0.007345 | 0.006118 | 0.013077 | 0.008976 | 0.011993 | 21.459 | No |
| rs72831345 | 10 | 63518748 | A/G | -0.065050 | 0.014213 | 0.020475 | 0.029155 | 0.020493 | 0.026747 | 0.008552 | 0.010624 | -0.019227 | 0.018953 | -0.001462 | 0.016866 | 20.947 | No |
| rs607562 | 11 | 100624538 | G/T | 0.055013 | 0.011791 | -0.018344 | 0.023850 | -0.006562 | 0.021864 | -0.003259 | 0.008827 | 0.002035 | 0.015882 | -0.001102 | 0.014233 | 21.769 | No |
| rs2728553 | 12 | 20217448 | G/T | 0.067365 | 0.012689 | -0.032311 | 0.025813 | -0.054058 | 0.023594 | -0.008525 | 0.009473 | -0.003550 | 0.017072 | 0.020806 | 0.015359 | 28.185 | No |
| rs7302981 | 12 | 50537815 | G/A | -0.053566 | 0.010284 | 0.022684 | 0.020751 | 0.028680 | 0.019396 | 0.005150 | 0.007705 | -0.009432 | 0.013590 | -0.005103 | 0.012482 | 27.130 | No |
| rs7497304 | 15 | 91429176 | T/G | 0.054265 | 0.010530 | -0.049505 | 0.021507 | 0.010984 | 0.020326 | -0.011540 | 0.007843 | 0.021769 | 0.014041 | 0.006720 | 0.013170 | 26.557 | No |
| rs236720 | 20 | 57702611 | A/C | -0.072719 | 0.015224 | -0.000304 | 0.031068 | 0.055620 | 0.029076 | 0.011115 | 0.011362 | -0.013618 | 0.020199 | -0.015119 | 0.018483 | 22.816 | No |

**Table S211:** Diastolic blood pressure → Neuroticism (10 SNPs, 0 at the stricter selection threshold)

| | | | | Exposure | | | | | | Outcome | | | | | | | |
|---|---|---|---|---|---|---|---|---|---|---|---|---|---|---|---|---|---|
| SNP | Chr | Position (bp) | EA/OA | $\hat{\gamma}_o$ | SE | $\hat{\gamma}_f$ | SE | $\hat{\gamma}_m$ | SE | $\hat{\beta}_o$ | SE | $\hat{\beta}_f$ | SE | $\hat{\beta}_m$ | SE | $F$ | Strict |
| rs28797622 | 1 | 197039800 | G/T | -0.051821 | 0.011147 | 0.029309 | 0.022967 | 0.052751 | 0.020955 | 0.012193 | 0.012439 | -0.031099 | 0.025007 | 0.005087 | 0.022674 | 21.612 | No |
| rs115821013 | 4 | 154033069 | A/G | -0.135220 | 0.026996 | 0.142983 | 0.054184 | 0.120903 | 0.051079 | -0.001881 | 0.029974 | -0.067466 | 0.058621 | 0.050406 | 0.055213 | 25.089 | No |
| rs142639572 | 6 | 127171051 | C/T | 0.049024 | 0.010384 | -0.040127 | 0.021122 | 0.005133 | 0.019250 | 0.018313 | 0.011583 | -0.060195 | 0.022984 | 0.026733 | 0.020832 | 22.289 | No |
| rs215122 | 7 | 18295790 | T/C | -0.045824 | 0.009892 | 0.050972 | 0.020133 | 0.028120 | 0.018809 | -0.015779 | 0.010975 | 0.018447 | 0.021774 | 0.002457 | 0.020254 | 21.459 | No |
| rs72831345 | 10 | 63518748 | A/G | -0.065050 | 0.014213 | 0.020475 | 0.029155 | 0.020493 | 0.026747 | -0.010348 | 0.015791 | 0.045079 | 0.031788 | -0.015195 | 0.028960 | 20.947 | No |
| rs607562 | 11 | 100624538 | G/T | 0.055013 | 0.011791 | -0.018344 | 0.023850 | -0.006562 | 0.021864 | 0.009329 | 0.013125 | -0.063103 | 0.026048 | 0.034935 | 0.023741 | 21.769 | No |
| rs2728553 | 12 | 20217448 | G/T | 0.067365 | 0.012689 | -0.032311 | 0.025813 | -0.054058 | 0.023594 | -0.011691 | 0.014133 | 0.031802 | 0.028110 | -0.016970 | 0.025635 | 28.185 | No |
| rs7302981 | 12 | 50537815 | G/A | -0.053566 | 0.010284 | 0.022684 | 0.020751 | 0.028680 | 0.019396 | -0.003954 | 0.011384 | -0.003974 | 0.022474 | 0.019068 | 0.020916 | 27.130 | No |
| rs7497304 | 15 | 91429176 | T/G | 0.054265 | 0.010530 | -0.049505 | 0.021507 | 0.010984 | 0.020326 | -0.012595 | 0.011665 | 0.002597 | 0.023366 | 0.009733 | 0.021948 | 26.557 | No |
| rs236720 | 20 | 57702611 | A/C | -0.072719 | 0.015224 | -0.000304 | 0.031068 | 0.055620 | 0.029076 | -0.035877 | 0.016925 | 0.055926 | 0.033652 | 0.015110 | 0.031343 | 22.816 | No |

**Table S212:** Diastolic blood pressure $\rightarrow$ Non-HDL cholesterol (10 SNPs, 0 at the stricter selection threshold)

| | | | | Exposure | | | | | | Outcome | | | | | | | |
|---|---|---|---|---|---|---|---|---|---|---|---|---|---|---|---|---|---|
| SNP | Chr | Position (bp) | EA/OA | $\hat{\gamma}_o$ | SE | $\hat{\gamma}_f$ | SE | $\hat{\gamma}_m$ | SE | $\hat{\beta}_o$ | SE | $\hat{\beta}_f$ | SE | $\hat{\beta}_m$ | SE | $F$ | Strict |
| rs28797622 | 1 | 197039800 | G/T | -0.051821 | 0.011147 | 0.029309 | 0.022967 | 0.052751 | 0.020955 | -0.008945 | 0.011336 | 0.027793 | 0.023262 | -0.018520 | 0.021250 | 21.612 | No |
| rs115821013 | 4 | 154033069 | A/G | -0.135220 | 0.026996 | 0.142983 | 0.054184 | 0.120903 | 0.051079 | -0.014434 | 0.027525 | 0.039096 | 0.055022 | 0.007880 | 0.051750 | 25.089 | No |
| rs142639572 | 6 | 127171051 | C/T | 0.049024 | 0.010384 | -0.040127 | 0.021122 | 0.005133 | 0.019250 | -0.016839 | 0.010550 | -0.006758 | 0.021363 | 0.016448 | 0.019502 | 22.289 | No |
| rs215122 | 7 | 18295790 | T/C | -0.045824 | 0.009892 | 0.050972 | 0.020133 | 0.028120 | 0.018809 | 0.012895 | 0.010059 | -0.025957 | 0.020375 | -0.001899 | 0.019045 | 21.459 | No |
| rs72831345 | 10 | 63518748 | A/G | -0.065050 | 0.014213 | 0.020475 | 0.029155 | 0.020493 | 0.026747 | -0.008895 | 0.014451 | 0.018851 | 0.029582 | 0.003106 | 0.027216 | 20.947 | No |
| rs607562 | 11 | 100624538 | G/T | 0.055013 | 0.011791 | -0.018344 | 0.023850 | -0.006562 | 0.021864 | -0.002354 | 0.011985 | 0.018430 | 0.024146 | -0.008257 | 0.022120 | 21.769 | No |
| rs2728553 | 12 | 20217448 | G/T | 0.067365 | 0.012689 | -0.032311 | 0.025813 | -0.054058 | 0.023594 | 0.005570 | 0.012933 | -0.045664 | 0.026176 | 0.043163 | 0.023957 | 28.185 | No |
| rs7302981 | 12 | 50537815 | G/A | -0.053566 | 0.010284 | 0.022684 | 0.020751 | 0.028680 | 0.019396 | 0.022277 | 0.010449 | -0.019921 | 0.020997 | 0.003106 | 0.019634 | 27.130 | No |
| rs7497304 | 15 | 91429176 | T/G | 0.054265 | 0.010530 | -0.049505 | 0.021507 | 0.010984 | 0.020326 | -0.000376 | 0.010729 | -0.027029 | 0.021778 | 0.017965 | 0.020593 | 26.557 | No |
| rs236720 | 20 | 57702611 | A/C | -0.072719 | 0.015224 | -0.000304 | 0.031068 | 0.055620 | 0.029076 | -0.003752 | 0.015437 | -0.004083 | 0.031418 | 0.001055 | 0.029440 | 22.816 | No |

**Table S213:** Diastolic blood pressure $\rightarrow$ Number of children (10 SNPs, 0 at the stricter selection threshold)

| | | | | Exposure | | | | | | Outcome | | | | | | | |
|---|---|---|---|---|---|---|---|---|---|---|---|---|---|---|---|---|---|
| SNP | Chr | Position (bp) | EA/OA | $\hat{\gamma}_o$ | SE | $\hat{\gamma}_f$ | SE | $\hat{\gamma}_m$ | SE | $\hat{\beta}_o$ | SE | $\hat{\beta}_f$ | SE | $\hat{\beta}_m$ | SE | $F$ | Strict |
| rs28797622 | 1 | 197039800 | G/T | -0.051821 | 0.011147 | 0.029309 | 0.022967 | 0.052751 | 0.020955 | -0.007625 | 0.011153 | -0.002053 | 0.022754 | 0.020386 | 0.020727 | 21.612 | No |
| rs115821013 | 4 | 154033069 | A/G | -0.135220 | 0.026996 | 0.142983 | 0.054184 | 0.120903 | 0.051079 | 0.024210 | 0.026906 | -0.029786 | 0.053725 | 0.004952 | 0.050494 | 25.089 | No |
| rs142639572 | 6 | 127171051 | C/T | 0.049024 | 0.010384 | -0.040127 | 0.021122 | 0.005133 | 0.019250 | 0.014892 | 0.010391 | -0.034966 | 0.020888 | 0.009751 | 0.018987 | 22.289 | No |
| rs215122 | 7 | 18295790 | T/C | -0.045824 | 0.009892 | 0.050972 | 0.020133 | 0.028120 | 0.018809 | 0.009163 | 0.009859 | 0.003713 | 0.019894 | -0.018417 | 0.018566 | 21.459 | No |
| rs72831345 | 10 | 63518748 | A/G | -0.065050 | 0.014213 | 0.020475 | 0.029155 | 0.020493 | 0.026747 | 0.006780 | 0.014195 | -0.006816 | 0.028848 | -0.003342 | 0.026418 | 20.947 | No |
| rs607562 | 11 | 100624538 | G/T | 0.055013 | 0.011791 | -0.018344 | 0.023850 | -0.006562 | 0.021864 | -0.005861 | 0.011799 | -0.010858 | 0.023622 | 0.030154 | 0.021632 | 21.769 | No |
| rs2728553 | 12 | 20217448 | G/T | 0.067365 | 0.012689 | -0.032311 | 0.025813 | -0.054058 | 0.023594 | 0.004899 | 0.012693 | 0.001430 | 0.025535 | -0.010594 | 0.023286 | 28.185 | No |
| rs7302981 | 12 | 50537815 | G/A | -0.053566 | 0.010284 | 0.022684 | 0.020751 | 0.028680 | 0.019396 | -0.003635 | 0.010238 | 0.011016 | 0.020535 | -0.000215 | 0.019175 | 27.130 | No |
| rs7497304 | 15 | 91429176 | T/G | 0.054265 | 0.010530 | -0.049505 | 0.021507 | 0.010984 | 0.020326 | -0.018959 | 0.010476 | -0.002096 | 0.021213 | 0.026628 | 0.020021 | 26.557 | No |
| rs236720 | 20 | 57702611 | A/C | -0.072719 | 0.015224 | -0.000304 | 0.031068 | 0.055620 | 0.029076 | -0.016972 | 0.015171 | 0.017332 | 0.030717 | 0.016929 | 0.028716 | 22.816 | No |

**Table S214:** Diastolic blood pressure $\rightarrow$ Self-rated health (10 SNPs, 0 at the stricter selection threshold)

| | | | | Exposure | | | | | | Outcome | | | | | | | |
|---|---|---|---|---|---|---|---|---|---|---|---|---|---|---|---|---|---|
| SNP | Chr | Position (bp) | EA/OA | $\hat{\gamma}_o$ | SE | $\hat{\gamma}_f$ | SE | $\hat{\gamma}_m$ | SE | $\hat{\beta}_o$ | SE | $\hat{\beta}_f$ | SE | $\hat{\beta}_m$ | SE | $F$ | Strict |
| rs28797622 | 1 | 197039800 | G/T | -0.051821 | 0.011147 | 0.029309 | 0.022967 | 0.052751 | 0.020955 | 0.003448 | 0.011190 | 0.019541 | 0.022810 | -0.031428 | 0.020782 | 21.612 | No |
| rs115821013 | 4 | 154033069 | A/G | -0.135220 | 0.026996 | 0.142983 | 0.054184 | 0.120903 | 0.051079 | 0.036222 | 0.027021 | 0.031466 | 0.053832 | -0.096743 | 0.050599 | 25.089 | No |
| rs142639572 | 6 | 127171051 | C/T | 0.049024 | 0.010384 | -0.040127 | 0.021122 | 0.005133 | 0.019250 | -0.007076 | 0.010421 | 0.026240 | 0.020937 | -0.016355 | 0.019039 | 22.289 | No |
| rs215122 | 7 | 18295790 | T/C | -0.045824 | 0.009892 | 0.050972 | 0.020133 | 0.028120 | 0.018809 | 0.027131 | 0.009908 | -0.009366 | 0.019949 | -0.036584 | 0.018624 | 21.459 | No |
| rs72831345 | 10 | 63518748 | A/G | -0.065050 | 0.014213 | 0.020475 | 0.029155 | 0.020493 | 0.026747 | -0.003029 | 0.014259 | 0.015716 | 0.028937 | 0.002754 | 0.026521 | 20.947 | No |
| rs607562 | 11 | 100624538 | G/T | 0.055013 | 0.011791 | -0.018344 | 0.023850 | -0.006562 | 0.021864 | -0.021506 | 0.011844 | 0.041851 | 0.023662 | -0.007307 | 0.021664 | 21.769 | No |
| rs2728553 | 12 | 20217448 | G/T | 0.067365 | 0.012689 | -0.032311 | 0.025813 | -0.054058 | 0.023594 | 0.003029 | 0.012749 | -0.006776 | 0.025632 | -0.002617 | 0.023389 | 28.185 | No |
| rs7302981 | 12 | 50537815 | G/A | -0.053566 | 0.010284 | 0.022684 | 0.020751 | 0.028680 | 0.019396 | 0.004741 | 0.010289 | -0.008163 | 0.020606 | 0.004003 | 0.019246 | 27.130 | No |
| rs7497304 | 15 | 91429176 | T/G | 0.054265 | 0.010530 | -0.049505 | 0.021507 | 0.010984 | 0.020326 | -0.008896 | 0.010527 | 0.009058 | 0.021278 | -0.006545 | 0.020091 | 26.557 | No |
| rs236720 | 20 | 57702611 | A/C | -0.072719 | 0.015224 | -0.000304 | 0.031068 | 0.055620 | 0.029076 | 0.032406 | 0.015253 | -0.021209 | 0.030823 | -0.022477 | 0.028821 | 22.816 | No |

**Table S215:** Diastolic blood pressure $\rightarrow$ Subjective well-being (10 SNPs, 0 at the stricter selection threshold)

| | | | | Exposure | | | | | | Outcome | | | | | | | |
|---|---|---|---|---|---|---|---|---|---|---|---|---|---|---|---|---|---|
| SNP | Chr | Position (bp) | EA/OA | $\hat{\gamma}_o$ | SE | $\hat{\gamma}_f$ | SE | $\hat{\gamma}_m$ | SE | $\hat{\beta}_o$ | SE | $\hat{\beta}_f$ | SE | $\hat{\beta}_m$ | SE | $F$ | Strict |
| rs28797622 | 1 | 197039800 | G/T | -0.051821 | 0.011147 | 0.029309 | 0.022967 | 0.052751 | 0.020955 | -0.031425 | 0.018141 | 0.027717 | 0.036644 | 0.039829 | 0.033814 | 21.612 | No |
| rs115821013 | 4 | 154033069 | A/G | -0.135220 | 0.026996 | 0.142983 | 0.054184 | 0.120903 | 0.051079 | -0.009859 | 0.044172 | 0.029790 | 0.087619 | -0.039400 | 0.082417 | 25.089 | No |
| rs142639572 | 6 | 127171051 | C/T | 0.049024 | 0.010384 | -0.040127 | 0.021122 | 0.005133 | 0.019250 | -0.003792 | 0.016703 | 0.015634 | 0.033525 | -0.020948 | 0.030855 | 22.289 | No |
| rs215122 | 7 | 18295790 | T/C | -0.045824 | 0.009892 | 0.050972 | 0.020133 | 0.028120 | 0.018809 | 0.035050 | 0.015866 | -0.062573 | 0.031704 | 0.007132 | 0.029836 | 21.459 | No |
| rs72831345 | 10 | 63518748 | A/G | -0.065050 | 0.014213 | 0.020475 | 0.029155 | 0.020493 | 0.026747 | -0.003540 | 0.022925 | -0.037680 | 0.045326 | 0.031918 | 0.040894 | 20.947 | No |
| rs607562 | 11 | 100624538 | G/T | 0.055013 | 0.011791 | -0.018344 | 0.023850 | -0.006562 | 0.021864 | 0.010882 | 0.019188 | 0.006278 | 0.037736 | -0.023244 | 0.034569 | 21.769 | No |
| rs2728553 | 12 | 20217448 | G/T | 0.067365 | 0.012689 | -0.032311 | 0.025813 | -0.054058 | 0.023594 | -0.013354 | 0.020516 | 0.055835 | 0.041379 | -0.037162 | 0.038209 | 28.185 | No |
| rs7302981 | 12 | 50537815 | G/A | -0.053566 | 0.010284 | 0.022684 | 0.020751 | 0.028680 | 0.019396 | 0.010828 | 0.016588 | -0.000521 | 0.032678 | -0.019729 | 0.030709 | 27.130 | No |
| rs7497304 | 15 | 91429176 | T/G | 0.054265 | 0.010530 | -0.049505 | 0.021507 | 0.010984 | 0.020326 | -0.003005 | 0.016914 | 0.012023 | 0.033906 | 0.015909 | 0.032447 | 26.557 | No |
| rs236720 | 20 | 57702611 | A/C | -0.072719 | 0.015224 | -0.000304 | 0.031068 | 0.055620 | 0.029076 | 0.018487 | 0.024461 | -0.071124 | 0.049258 | 0.026521 | 0.045959 | 22.816 | No |

**Table S216:** Diastolic blood pressure $\rightarrow$ Systolic blood pressure (10 SNPs, 0 at the stricter selection threshold)

| | | | | Exposure | | | | | | Outcome | | | | | | | |
|---|---|---|---|---|---|---|---|---|---|---|---|---|---|---|---|---|---|
| SNP | Chr | Position (bp) | EA/OA | $\hat{\gamma}_o$ | SE | $\hat{\gamma}_f$ | SE | $\hat{\gamma}_m$ | SE | $\hat{\beta}_o$ | SE | $\hat{\beta}_f$ | SE | $\hat{\beta}_m$ | SE | $F$ | Strict |
| rs28797622 | 1 | 197039800 | G/T | -0.051821 | 0.011147 | 0.029309 | 0.022967 | 0.052751 | 0.020955 | -0.038362 | 0.011153 | 0.014559 | 0.022915 | 0.040674 | 0.020901 | 21.612 | No |
| rs115821013 | 4 | 154033069 | A/G | -0.135220 | 0.026996 | 0.142983 | 0.054184 | 0.120903 | 0.051079 | -0.100148 | 0.026999 | 0.050968 | 0.054045 | 0.141433 | 0.050891 | 25.089 | No |
| rs142639572 | 6 | 127171051 | C/T | 0.049024 | 0.010384 | -0.040127 | 0.021122 | 0.005133 | 0.019250 | 0.051488 | 0.010384 | -0.024883 | 0.021060 | -0.015307 | 0.019189 | 22.289 | No |
| rs215122 | 7 | 18295790 | T/C | -0.045824 | 0.009892 | 0.050972 | 0.020133 | 0.028120 | 0.018809 | -0.029232 | 0.009894 | 0.032243 | 0.020065 | 0.011721 | 0.018744 | 21.459 | No |
| rs72831345 | 10 | 63518748 | A/G | -0.065050 | 0.014213 | 0.020475 | 0.029155 | 0.020493 | 0.026747 | -0.066081 | 0.014229 | 0.017750 | 0.029085 | 0.032662 | 0.026668 | 20.947 | No |
| rs607562 | 11 | 100624538 | G/T | 0.055013 | 0.011791 | -0.018344 | 0.023850 | -0.006562 | 0.021864 | 0.058797 | 0.011799 | -0.010291 | 0.023790 | -0.021781 | 0.021801 | 21.769 | No |
| rs2728553 | 12 | 20217448 | G/T | 0.067365 | 0.012689 | -0.032311 | 0.025813 | -0.054058 | 0.023594 | 0.049879 | 0.012690 | -0.041116 | 0.025741 | -0.038545 | 0.023520 | 28.185 | No |
| rs7302981 | 12 | 50537815 | G/A | -0.053566 | 0.010284 | 0.022684 | 0.020751 | 0.028680 | 0.019396 | -0.031392 | 0.010284 | 0.001015 | 0.020700 | 0.019580 | 0.019346 | 27.130 | No |
| rs7497304 | 15 | 91429176 | T/G | 0.054265 | 0.010530 | -0.049505 | 0.021507 | 0.010984 | 0.020326 | 0.051260 | 0.010533 | -0.036906 | 0.021439 | 0.008687 | 0.020264 | 26.557 | No |
| rs236720 | 20 | 57702611 | A/C | -0.072719 | 0.015224 | -0.000304 | 0.031068 | 0.055620 | 0.029076 | -0.057840 | 0.015223 | 0.008526 | 0.030961 | 0.033041 | 0.028968 | 22.816 | No |

### Drinks per week

**Table S217:** Drinks per week $\rightarrow$ Age at first birth (3 SNPs, 0 at the stricter selection threshold)

| | | | | Exposure | | | | | | Outcome | | | | | | | |
|---|---|---|---|---|---|---|---|---|---|---|---|---|---|---|---|---|---|
| SNP | Chr | Position (bp) | EA/OA | $\hat{\gamma}_o$ | SE | $\hat{\gamma}_f$ | SE | $\hat{\gamma}_m$ | SE | $\hat{\beta}_o$ | SE | $\hat{\beta}_f$ | SE | $\hat{\beta}_m$ | SE | $F$ | Strict |
| rs1413298 | 9 | 101823373 | G/A | 0.087613 | 0.018797 | -0.107369 | 0.038385 | -0.060167 | 0.036133 | 0.014994 | 0.016632 | 0.005919 | 0.035041 | -0.038033 | 0.032333 | 21.725 | No |
| rs12282048 | 11 | 5728212 | A/G | -0.085225 | 0.018583 | 0.093631 | 0.037591 | 0.058201 | 0.034326 | -0.027825 | 0.016370 | 0.038631 | 0.034044 | 0.022758 | 0.030971 | 21.033 | No |
| rs16940040 | 18 | 44334726 | T/C | 0.139999 | 0.030033 | -0.159983 | 0.061814 | -0.121370 | 0.057792 | 0.012787 | 0.026266 | -0.088884 | 0.055981 | 0.048586 | 0.051254 | 21.730 | No |

**Table S218:** Drinks per week $\rightarrow$ Age at menarche (3 SNPs, 0 at the stricter selection threshold)

| | | | | Exposure | | | | | | Outcome | | | | | | | |
|---|---|---|---|---|---|---|---|---|---|---|---|---|---|---|---|---|---|
| SNP | Chr | Position (bp) | EA/OA | $\hat{\gamma}_o$ | SE | $\hat{\gamma}_f$ | SE | $\hat{\gamma}_m$ | SE | $\hat{\beta}_o$ | SE | $\hat{\beta}_f$ | SE | $\hat{\beta}_m$ | SE | $F$ | Strict |
| rs1413298 | 9 | 101823373 | G/A | 0.087613 | 0.018797 | -0.107369 | 0.038385 | -0.060167 | 0.036133 | -0.002983 | 0.014260 | -0.006284 | 0.028712 | -0.003415 | 0.026428 | 21.725 | No |
| rs12282048 | 11 | 5728212 | A/G | -0.085225 | 0.018583 | 0.093631 | 0.037591 | 0.058201 | 0.034326 | -0.008698 | 0.014008 | 0.018087 | 0.027853 | -0.007199 | 0.025114 | 21.033 | No |
| rs16940040 | 18 | 44334726 | T/C | 0.139999 | 0.030033 | -0.159983 | 0.061814 | -0.121370 | 0.057792 | -0.025543 | 0.022514 | -0.039586 | 0.045315 | 0.046860 | 0.041513 | 21.730 | No |

**Table S219:** Drinks per week $\rightarrow$ Asthma (3 SNPs, 0 at the stricter selection threshold)

| | | | | Exposure | | | | | | Outcome | | | | | | | |
|---|---|---|---|---|---|---|---|---|---|---|---|---|---|---|---|---|---|
| SNP | Chr | Position (bp) | EA/OA | $\hat{\gamma}_o$ | SE | $\hat{\gamma}_f$ | SE | $\hat{\gamma}_m$ | SE | $\hat{\beta}_o$ | SE | $\hat{\beta}_f$ | SE | $\hat{\beta}_m$ | SE | $F$ | Strict |
| rs1413298 | 9 | 101823373 | G/A | 0.087613 | 0.018797 | -0.107369 | 0.038385 | -0.060167 | 0.036133 | -0.002211 | 0.004026 | 0.002762 | 0.008139 | 0.006840 | 0.007558 | 21.725 | No |
| rs12282048 | 11 | 5728212 | A/G | -0.085225 | 0.018583 | 0.093631 | 0.037591 | 0.058201 | 0.034326 | -0.000081 | 0.003941 | -0.012699 | 0.007873 | 0.011580 | 0.007156 | 21.033 | No |
| rs16940040 | 18 | 44334726 | T/C | 0.139999 | 0.030033 | -0.159983 | 0.061814 | -0.121370 | 0.057792 | 0.003768 | 0.006381 | -0.008093 | 0.012911 | -0.001260 | 0.011962 | 21.730 | No |

**Table S220:** Drinks per week $\rightarrow$ BMI (3 SNPs, 0 at the stricter selection threshold)

| | | | | Exposure | | | | | | Outcome | | | | | | | |
|---|---|---|---|---|---|---|---|---|---|---|---|---|---|---|---|---|---|
| SNP | Chr | Position (bp) | EA/OA | $\hat{\gamma}_o$ | SE | $\hat{\gamma}_f$ | SE | $\hat{\gamma}_m$ | SE | $\hat{\beta}_o$ | SE | $\hat{\beta}_f$ | SE | $\hat{\beta}_m$ | SE | $F$ | Strict |
| rs1413298 | 9 | 101823373 | G/A | 0.087613 | 0.018797 | -0.107369 | 0.038385 | -0.060167 | 0.036133 | 0.002617 | 0.010443 | -0.001577 | 0.021277 | 0.003185 | 0.019797 | 21.725 | No |
| rs12282048 | 11 | 5728212 | A/G | -0.085225 | 0.018583 | 0.093631 | 0.037591 | 0.058201 | 0.034326 | -0.017418 | 0.010150 | 0.035519 | 0.020506 | 0.002968 | 0.018707 | 21.033 | No |
| rs16940040 | 18 | 44334726 | T/C | 0.139999 | 0.030033 | -0.159983 | 0.061814 | -0.121370 | 0.057792 | -0.008102 | 0.016506 | 0.030608 | 0.033727 | -0.010880 | 0.031348 | 21.730 | No |

**Table S221:** Drinks per week $\rightarrow$ Cigarettes per day (3 SNPs, 0 at the stricter selection threshold)

| | | | | Exposure | | | | | | Outcome | | | | | | | |
|---|---|---|---|---|---|---|---|---|---|---|---|---|---|---|---|---|---|
| SNP | Chr | Position (bp) | EA/OA | $\hat{\gamma}_o$ | SE | $\hat{\gamma}_f$ | SE | $\hat{\gamma}_m$ | SE | $\hat{\beta}_o$ | SE | $\hat{\beta}_f$ | SE | $\hat{\beta}_m$ | SE | $F$ | Strict |
| rs1413298 | 9 | 101823373 | G/A | 0.087613 | 0.018797 | -0.107369 | 0.038385 | -0.060167 | 0.036133 | -0.003482 | 0.019498 | 0.026269 | 0.041751 | 0.000753 | 0.038743 | 21.725 | No |
| rs12282048 | 11 | 5728212 | A/G | -0.085225 | 0.018583 | 0.093631 | 0.037591 | 0.058201 | 0.034326 | -0.012394 | 0.019054 | 0.005004 | 0.039429 | 0.010200 | 0.035970 | 21.033 | No |
| rs16940040 | 18 | 44334726 | T/C | 0.139999 | 0.030033 | -0.159983 | 0.061814 | -0.121370 | 0.057792 | -0.000768 | 0.031562 | 0.059148 | 0.065206 | -0.071030 | 0.061113 | 21.730 | No |

**Table S222:** Drinks per week → Cognitive performance (3 SNPs, 0 at the stricter selection threshold)

| | | | | Exposure | | | | | | Outcome | | | | | | | |
|---|---|---|---|---|---|---|---|---|---|---|---|---|---|---|---|---|---|
| SNP | Chr | Position (bp) | EA/OA | $\hat{\gamma}_o$ | SE | $\hat{\gamma}_f$ | SE | $\hat{\gamma}_m$ | SE | $\hat{\beta}_o$ | SE | $\hat{\beta}_f$ | SE | $\hat{\beta}_m$ | SE | $F$ | Strict |
| rs1413298 | 9 | 101823373 | G/A | 0.087613 | 0.018797 | -0.107369 | 0.038385 | -0.060167 | 0.036133 | 0.036281 | 0.016877 | -0.055421 | 0.033843 | -0.002409 | 0.031839 | 21.725 | No |
| rs12282048 | 11 | 5728212 | A/G | -0.085225 | 0.018583 | 0.093631 | 0.037591 | 0.058201 | 0.034326 | 0.015249 | 0.016420 | -0.020184 | 0.032586 | -0.013904 | 0.030143 | 21.033 | No |
| rs16940040 | 18 | 44334726 | T/C | 0.139999 | 0.030033 | -0.159983 | 0.061814 | -0.121370 | 0.057792 | 0.056495 | 0.026728 | -0.082659 | 0.053573 | -0.027001 | 0.049922 | 21.730 | No |

**Table S223:** Drinks per week → Depressive symptoms (3 SNPs, 0 at the stricter selection threshold)

| | | | | Exposure | | | | | | Outcome | | | | | | | |
|---|---|---|---|---|---|---|---|---|---|---|---|---|---|---|---|---|---|
| SNP | Chr | Position (bp) | EA/OA | $\hat{\gamma}_o$ | SE | $\hat{\gamma}_f$ | SE | $\hat{\gamma}_m$ | SE | $\hat{\beta}_o$ | SE | $\hat{\beta}_f$ | SE | $\hat{\beta}_m$ | SE | $F$ | Strict |
| rs1413298 | 9 | 101823373 | G/A | 0.087613 | 0.018797 | -0.107369 | 0.038385 | -0.060167 | 0.036133 | 0.007612 | 0.011201 | -0.012357 | 0.022616 | -0.006131 | 0.020987 | 21.725 | No |
| rs12282048 | 11 | 5728212 | A/G | -0.085225 | 0.018583 | 0.093631 | 0.037591 | 0.058201 | 0.034326 | -0.009728 | 0.010963 | 0.006518 | 0.021923 | 0.011211 | 0.019923 | 21.033 | No |
| rs16940040 | 18 | 44334726 | T/C | 0.139999 | 0.030033 | -0.159983 | 0.061814 | -0.121370 | 0.057792 | 0.028427 | 0.017728 | 0.063061 | 0.035838 | -0.120939 | 0.033225 | 21.730 | No |

**Table S224:** Drinks per week → Diastolic blood pressure (3 SNPs, 0 at the stricter selection threshold)

| | | | | Exposure | | | | | | Outcome | | | | | | | |
|---|---|---|---|---|---|---|---|---|---|---|---|---|---|---|---|---|---|
| SNP | Chr | Position (bp) | EA/OA | $\hat{\gamma}_o$ | SE | $\hat{\gamma}_f$ | SE | $\hat{\gamma}_m$ | SE | $\hat{\beta}_o$ | SE | $\hat{\beta}_f$ | SE | $\hat{\beta}_m$ | SE | $F$ | Strict |
| rs1413298 | 9 | 101823373 | G/A | 0.087613 | 0.018797 | -0.107369 | 0.038385 | -0.060167 | 0.036133 | -0.008537 | 0.010797 | -0.000794 | 0.022054 | 0.029903 | 0.020512 | 21.725 | No |
| rs12282048 | 11 | 5728212 | A/G | -0.085225 | 0.018583 | 0.093631 | 0.037591 | 0.058201 | 0.034326 | -0.032614 | 0.010507 | 0.017260 | 0.021269 | 0.040275 | 0.019393 | 21.033 | No |
| rs16940040 | 18 | 44334726 | T/C | 0.139999 | 0.030033 | -0.159983 | 0.061814 | -0.121370 | 0.057792 | 0.040807 | 0.017103 | -0.037961 | 0.035027 | -0.037624 | 0.032551 | 21.730 | No |

**Table S225:** Drinks per week → Eczema (3 SNPs, 0 at the stricter selection threshold)

| | | | | Exposure | | | | | | Outcome | | | | | | | |
|---|---|---|---|---|---|---|---|---|---|---|---|---|---|---|---|---|---|
| SNP | Chr | Position (bp) | EA/OA | $\hat{\gamma}_o$ | SE | $\hat{\gamma}_f$ | SE | $\hat{\gamma}_m$ | SE | $\hat{\beta}_o$ | SE | $\hat{\beta}_f$ | SE | $\hat{\beta}_m$ | SE | $F$ | Strict |
| rs1413298 | 9 | 101823373 | G/A | 0.087613 | 0.018797 | -0.107369 | 0.038385 | -0.060167 | 0.036133 | 0.001536 | 0.001997 | -0.000890 | 0.004039 | -0.001773 | 0.003758 | 21.725 | No |
| rs12282048 | 11 | 5728212 | A/G | -0.085225 | 0.018583 | 0.093631 | 0.037591 | 0.058201 | 0.034326 | -0.000146 | 0.001960 | -0.002990 | 0.003915 | 0.004946 | 0.003549 | 21.033 | No |
| rs16940040 | 18 | 44334726 | T/C | 0.139999 | 0.030033 | -0.159983 | 0.061814 | -0.121370 | 0.057792 | 0.000203 | 0.003160 | -0.001614 | 0.006409 | 0.001376 | 0.005928 | 21.730 | No |

**Table S226:** Drinks per week → Educational attainment (3 SNPs, 0 at the stricter selection threshold)

| | | | | Exposure | | | | | | Outcome | | | | | | | |
|---|---|---|---|---|---|---|---|---|---|---|---|---|---|---|---|---|---|
| SNP | Chr | Position (bp) | EA/OA | $\hat{\gamma}_o$ | SE | $\hat{\gamma}_f$ | SE | $\hat{\gamma}_m$ | SE | $\hat{\beta}_o$ | SE | $\hat{\beta}_f$ | SE | $\hat{\beta}_m$ | SE | $F$ | Strict |
| rs1413298 | 9 | 101823373 | G/A | 0.087613 | 0.018797 | -0.107369 | 0.038385 | -0.060167 | 0.036133 | 0.011225 | 0.009906 | 0.001250 | 0.019954 | -0.022887 | 0.018586 | 21.725 | No |
| rs12282048 | 11 | 5728212 | A/G | -0.085225 | 0.018583 | 0.093631 | 0.037591 | 0.058201 | 0.034326 | -0.003019 | 0.009550 | 0.016885 | 0.019164 | -0.010788 | 0.017542 | 21.033 | No |
| rs16940040 | 18 | 44334726 | T/C | 0.139999 | 0.030033 | -0.159983 | 0.061814 | -0.121370 | 0.057792 | 0.014227 | 0.015653 | -0.032784 | 0.031672 | 0.013440 | 0.029430 | 21.730 | No |

**Table S227:** Drinks per week → Ever smoked (3 SNPs, 0 at the stricter selection threshold)

| | | | | Exposure | | | | | | Outcome | | | | | | | |
|---|---|---|---|---|---|---|---|---|---|---|---|---|---|---|---|---|---|
| SNP | Chr | Position (bp) | EA/OA | $\hat{\gamma}_o$ | SE | $\hat{\gamma}_f$ | SE | $\hat{\gamma}_m$ | SE | $\hat{\beta}_o$ | SE | $\hat{\beta}_f$ | SE | $\hat{\beta}_m$ | SE | $F$ | Strict |
| rs1413298 | 9 | 101823373 | G/A | 0.087613 | 0.018797 | -0.107369 | 0.038385 | -0.060167 | 0.036133 | 0.003358 | 0.005309 | -0.018404 | 0.010853 | 0.009346 | 0.010090 | 21.725 | No |
| rs12282048 | 11 | 5728212 | A/G | -0.085225 | 0.018583 | 0.093631 | 0.037591 | 0.058201 | 0.034326 | -0.007161 | 0.005179 | 0.004922 | 0.010484 | 0.009870 | 0.009549 | 21.033 | No |
| rs16940040 | 18 | 44334726 | T/C | 0.139999 | 0.030033 | -0.159983 | 0.061814 | -0.121370 | 0.057792 | 0.010383 | 0.008405 | 0.032771 | 0.017224 | -0.050963 | 0.016000 | 21.730 | No |

**Table S228:** Drinks per week → Ever used cannabis (3 SNPs, 0 at the stricter selection threshold)

| | | | | Exposure | | | | | | Outcome | | | | | | | |
|---|---|---|---|---|---|---|---|---|---|---|---|---|---|---|---|---|---|
| SNP | Chr | Position (bp) | EA/OA | $\hat{\gamma}_o$ | SE | $\hat{\gamma}_f$ | SE | $\hat{\gamma}_m$ | SE | $\hat{\beta}_o$ | SE | $\hat{\beta}_f$ | SE | $\hat{\beta}_m$ | SE | $F$ | Strict |
| rs1413298 | 9 | 101823373 | G/A | 0.087613 | 0.018797 | -0.107369 | 0.038385 | -0.060167 | 0.036133 | 0.000580 | 0.007338 | 0.002743 | 0.015051 | -0.004666 | 0.014165 | 21.725 | No |
| rs12282048 | 11 | 5728212 | A/G | -0.085225 | 0.018583 | 0.093631 | 0.037591 | 0.058201 | 0.034326 | -0.006807 | 0.007239 | 0.012875 | 0.014717 | -0.006570 | 0.013444 | 21.033 | No |
| rs16940040 | 18 | 44334726 | T/C | 0.139999 | 0.030033 | -0.159983 | 0.061814 | -0.121370 | 0.057792 | 0.006085 | 0.011719 | 0.007917 | 0.024185 | -0.017926 | 0.022621 | 21.730 | No |

**Table S229:** Drinks per week → $\text{FEV}_1$ (3 SNPs, 0 at the stricter selection threshold)

| | | | | Exposure | | | | | | Outcome | | | | | | | |
|---|---|---|---|---|---|---|---|---|---|---|---|---|---|---|---|---|---|
| SNP | Chr | Position (bp) | EA/OA | $\hat{\gamma}_o$ | SE | $\hat{\gamma}_f$ | SE | $\hat{\gamma}_m$ | SE | $\hat{\beta}_o$ | SE | $\hat{\beta}_f$ | SE | $\hat{\beta}_m$ | SE | $F$ | Strict |
| rs1413298 | 9 | 101823373 | G/A | 0.087613 | 0.018797 | -0.107369 | 0.038385 | -0.060167 | 0.036133 | 0.019299 | 0.010021 | -0.027318 | 0.020256 | -0.009796 | 0.018821 | 21.725 | No |
| rs12282048 | 11 | 5728212 | A/G | -0.085225 | 0.018583 | 0.093631 | 0.037591 | 0.058201 | 0.034326 | -0.010298 | 0.009804 | 0.017644 | 0.019634 | -0.002593 | 0.017878 | 21.033 | No |
| rs16940040 | 18 | 44334726 | T/C | 0.139999 | 0.030033 | -0.159983 | 0.061814 | -0.121370 | 0.057792 | -0.008835 | 0.015881 | -0.020961 | 0.032234 | 0.036627 | 0.029962 | 21.730 | No |

**Table S230:** Drinks per week → Hay fever (3 SNPs, 0 at the stricter selection threshold)

| | | | | Exposure | | | | | | Outcome | | | | | | | |
|---|---|---|---|---|---|---|---|---|---|---|---|---|---|---|---|---|---|
| SNP | Chr | Position (bp) | EA/OA | $\hat{\gamma}_o$ | SE | $\hat{\gamma}_f$ | SE | $\hat{\gamma}_m$ | SE | $\hat{\beta}_o$ | SE | $\hat{\beta}_f$ | SE | $\hat{\beta}_m$ | SE | $F$ | Strict |
| rs1413298 | 9 | 101823373 | G/A | 0.087613 | 0.018797 | -0.107369 | 0.038385 | -0.060167 | 0.036133 | 0.003764 | 0.004362 | 0.013711 | 0.008983 | -0.012833 | 0.008370 | 21.725 | No |
| rs12282048 | 11 | 5728212 | A/G | -0.085225 | 0.018583 | 0.093631 | 0.037591 | 0.058201 | 0.034326 | 0.009306 | 0.004251 | -0.013852 | 0.008681 | -0.004697 | 0.007929 | 21.033 | No |
| rs16940040 | 18 | 44334726 | T/C | 0.139999 | 0.030033 | -0.159983 | 0.061814 | -0.121370 | 0.057792 | 0.000402 | 0.006894 | -0.020568 | 0.014279 | 0.014130 | 0.013249 | 21.730 | No |

**Table S231:** Drinks per week → HDL cholesterol (3 SNPs, 0 at the stricter selection threshold)

| | | | | Exposure | | | | | | Outcome | | | | | | | |
|---|---|---|---|---|---|---|---|---|---|---|---|---|---|---|---|---|---|
| SNP | Chr | Position (bp) | EA/OA | $\hat{\gamma}_o$ | SE | $\hat{\gamma}_f$ | SE | $\hat{\gamma}_m$ | SE | $\hat{\beta}_o$ | SE | $\hat{\beta}_f$ | SE | $\hat{\beta}_m$ | SE | $F$ | Strict |
| rs1413298 | 9 | 101823373 | G/A | 0.087613 | 0.018797 | -0.107369 | 0.038385 | -0.060167 | 0.036133 | 0.012046 | 0.011333 | 0.009468 | 0.023153 | -0.022410 | 0.021579 | 21.725 | No |
| rs12282048 | 11 | 5728212 | A/G | -0.085225 | 0.018583 | 0.093631 | 0.037591 | 0.058201 | 0.034326 | -0.015226 | 0.010986 | -0.007573 | 0.022381 | 0.030489 | 0.020484 | 21.033 | No |
| rs16940040 | 18 | 44334726 | T/C | 0.139999 | 0.030033 | -0.159983 | 0.061814 | -0.121370 | 0.057792 | -0.009639 | 0.017956 | 0.043774 | 0.036555 | -0.027359 | 0.033955 | 21.730 | No |

**Table S232:** Drinks per week → Height (3 SNPs, 0 at the stricter selection threshold)

| | | | | Exposure | | | | | | Outcome | | | | | | | |
|---|---|---|---|---|---|---|---|---|---|---|---|---|---|---|---|---|---|
| SNP | Chr | Position (bp) | EA/OA | $\hat{\gamma}_o$ | SE | $\hat{\gamma}_f$ | SE | $\hat{\gamma}_m$ | SE | $\hat{\beta}_o$ | SE | $\hat{\beta}_f$ | SE | $\hat{\beta}_m$ | SE | $F$ | Strict |
| rs1413298 | 9 | 101823373 | G/A | 0.087613 | 0.018797 | -0.107369 | 0.038385 | -0.060167 | 0.036133 | 0.005152 | 0.008954 | -0.024112 | 0.017850 | -0.005530 | 0.016662 | 21.725 | No |
| rs12282048 | 11 | 5728212 | A/G | -0.085225 | 0.018583 | 0.093631 | 0.037591 | 0.058201 | 0.034326 | 0.003518 | 0.008595 | -0.040334 | 0.017096 | 0.036017 | 0.015715 | 21.033 | No |
| rs16940040 | 18 | 44334726 | T/C | 0.139999 | 0.030033 | -0.159983 | 0.061814 | -0.121370 | 0.057792 | 0.003024 | 0.014107 | -0.017318 | 0.028322 | -0.011117 | 0.026450 | 21.730 | No |

**Table S233:** Drinks per week → Hourly income (3 SNPs, 0 at the stricter selection threshold)

| | | | | Exposure | | | | | | Outcome | | | | | | | |
|---|---|---|---|---|---|---|---|---|---|---|---|---|---|---|---|---|---|
| SNP | Chr | Position (bp) | EA/OA | $\hat{\gamma}_o$ | SE | $\hat{\gamma}_f$ | SE | $\hat{\gamma}_m$ | SE | $\hat{\beta}_o$ | SE | $\hat{\beta}_f$ | SE | $\hat{\beta}_m$ | SE | $F$ | Strict |
| rs1413298 | 9 | 101823373 | G/A | 0.087613 | 0.018797 | -0.107369 | 0.038385 | -0.060167 | 0.036133 | 0.016178 | 0.013011 | -0.007528 | 0.024289 | -0.015948 | 0.022186 | 21.725 | No |
| rs12282048 | 11 | 5728212 | A/G | -0.085225 | 0.018583 | 0.093631 | 0.037591 | 0.058201 | 0.034326 | -0.001944 | 0.012654 | 0.020367 | 0.023395 | -0.010093 | 0.020945 | 21.033 | No |
| rs16940040 | 18 | 44334726 | T/C | 0.139999 | 0.030033 | -0.159983 | 0.061814 | -0.121370 | 0.057792 | -0.001250 | 0.020474 | 0.010882 | 0.038197 | -0.012529 | 0.034897 | 21.730 | No |

**Table S234:** Drinks per week → Household income (3 SNPs, 0 at the stricter selection threshold)

| | | | | Exposure | | | | | | Outcome | | | | | | | |
|---|---|---|---|---|---|---|---|---|---|---|---|---|---|---|---|---|---|
| SNP | Chr | Position (bp) | EA/OA | $\hat{\gamma}_o$ | SE | $\hat{\gamma}_f$ | SE | $\hat{\gamma}_m$ | SE | $\hat{\beta}_o$ | SE | $\hat{\beta}_f$ | SE | $\hat{\beta}_m$ | SE | $F$ | Strict |
| rs1413298 | 9 | 101823373 | G/A | 0.087613 | 0.018797 | -0.107369 | 0.038385 | -0.060167 | 0.036133 | 0.022989 | 0.010564 | -0.042213 | 0.021085 | -0.002195 | 0.019587 | 21.725 | No |
| rs12282048 | 11 | 5728212 | A/G | -0.085225 | 0.018583 | 0.093631 | 0.037591 | 0.058201 | 0.034326 | 0.004239 | 0.010290 | 0.001368 | 0.020385 | -0.010000 | 0.018521 | 21.033 | No |
| rs16940040 | 18 | 44334726 | T/C | 0.139999 | 0.030033 | -0.159983 | 0.061814 | -0.121370 | 0.057792 | -0.016603 | 0.016713 | 0.014649 | 0.033404 | 0.017584 | 0.030866 | 21.730 | No |

**Table S235:** Drinks per week → Migraine (3 SNPs, 0 at the stricter selection threshold)

| | | | | Exposure | | | | | | Outcome | | | | | | | |
|---|---|---|---|---|---|---|---|---|---|---|---|---|---|---|---|---|---|
| SNP | Chr | Position (bp) | EA/OA | $\hat{\gamma}_o$ | SE | $\hat{\gamma}_f$ | SE | $\hat{\gamma}_m$ | SE | $\hat{\beta}_o$ | SE | $\hat{\beta}_f$ | SE | $\hat{\beta}_m$ | SE | $F$ | Strict |
| rs1413298 | 9 | 101823373 | G/A | 0.087613 | 0.018797 | -0.107369 | 0.038385 | -0.060167 | 0.036133 | 0.002104 | 0.003451 | 0.004782 | 0.007003 | -0.008250 | 0.006504 | 21.725 | No |
| rs12282048 | 11 | 5728212 | A/G | -0.085225 | 0.018583 | 0.093631 | 0.037591 | 0.058201 | 0.034326 | 0.002272 | 0.003388 | -0.001322 | 0.006779 | 0.000367 | 0.006150 | 21.033 | No |
| rs16940040 | 18 | 44334726 | T/C | 0.139999 | 0.030033 | -0.159983 | 0.061814 | -0.121370 | 0.057792 | -0.003850 | 0.005478 | 0.007234 | 0.011064 | -0.003685 | 0.010262 | 21.730 | No |

**Table S236:** Drinks per week → Morningness (3 SNPs, 0 at the stricter selection threshold)

| | | | | Exposure | | | | | | Outcome | | | | | | | |
|---|---|---|---|---|---|---|---|---|---|---|---|---|---|---|---|---|---|
| SNP | Chr | Position (bp) | EA/OA | $\hat{\gamma}_o$ | SE | $\hat{\gamma}_f$ | SE | $\hat{\gamma}_m$ | SE | $\hat{\beta}_o$ | SE | $\hat{\beta}_f$ | SE | $\hat{\beta}_m$ | SE | $F$ | Strict |
| rs1413298 | 9 | 101823373 | G/A | 0.087613 | 0.018797 | -0.107369 | 0.038385 | -0.060167 | 0.036133 | -0.002157 | 0.010864 | 0.009633 | 0.022010 | -0.005451 | 0.020443 | 21.725 | No |
| rs12282048 | 11 | 5728212 | A/G | -0.085225 | 0.018583 | 0.093631 | 0.037591 | 0.058201 | 0.034326 | 0.004877 | 0.010638 | -0.012558 | 0.021292 | 0.009356 | 0.019356 | 21.033 | No |
| rs16940040 | 18 | 44334726 | T/C | 0.139999 | 0.030033 | -0.159983 | 0.061814 | -0.121370 | 0.057792 | -0.022133 | 0.017200 | 0.023124 | 0.034896 | 0.031255 | 0.032387 | 21.730 | No |

**Table S237:** Drinks per week $\rightarrow$ Myopia (3 SNPs, 0 at the stricter selection threshold)

| | | | | Exposure | | | | | | Outcome | | | | | | | |
|---|---|---|---|---|---|---|---|---|---|---|---|---|---|---|---|---|---|
| SNP | Chr | Position (bp) | EA/OA | $\hat{\gamma}_o$ | SE | $\hat{\gamma}_f$ | SE | $\hat{\gamma}_m$ | SE | $\hat{\beta}_o$ | SE | $\hat{\beta}_f$ | SE | $\hat{\beta}_m$ | SE | $F$ | Strict |
| rs1413298 | 9 | 101823373 | G/A | 0.087613 | 0.018797 | -0.107369 | 0.038385 | -0.060167 | 0.036133 | -0.003777 | 0.008056 | 0.005963 | 0.014360 | 0.008527 | 0.013102 | 21.725 | No |
| rs12282048 | 11 | 5728212 | A/G | -0.085225 | 0.018583 | 0.093631 | 0.037591 | 0.058201 | 0.034326 | 0.009455 | 0.007883 | -0.013359 | 0.013964 | -0.004192 | 0.012468 | 21.033 | No |
| rs16940040 | 18 | 44334726 | T/C | 0.139999 | 0.030033 | -0.159983 | 0.061814 | -0.121370 | 0.057792 | 0.010372 | 0.012827 | 0.004703 | 0.023055 | -0.028791 | 0.020766 | 21.730 | No |

**Table S238:** Drinks per week $\rightarrow$ Neuroticism (3 SNPs, 0 at the stricter selection threshold)

| | | | | Exposure | | | | | | Outcome | | | | | | | |
|---|---|---|---|---|---|---|---|---|---|---|---|---|---|---|---|---|---|
| SNP | Chr | Position (bp) | EA/OA | $\hat{\gamma}_o$ | SE | $\hat{\gamma}_f$ | SE | $\hat{\gamma}_m$ | SE | $\hat{\beta}_o$ | SE | $\hat{\beta}_f$ | SE | $\hat{\beta}_m$ | SE | $F$ | Strict |
| rs1413298 | 9 | 101823373 | G/A | 0.087613 | 0.018797 | -0.107369 | 0.038385 | -0.060167 | 0.036133 | 0.019180 | 0.011967 | 0.012958 | 0.024087 | -0.054338 | 0.022351 | 21.725 | No |
| rs12282048 | 11 | 5728212 | A/G | -0.085225 | 0.018583 | 0.093631 | 0.037591 | 0.058201 | 0.034326 | -0.015021 | 0.011724 | 0.030723 | 0.023098 | 0.004791 | 0.020974 | 21.033 | No |
| rs16940040 | 18 | 44334726 | T/C | 0.139999 | 0.030033 | -0.159983 | 0.061814 | -0.121370 | 0.057792 | 0.000495 | 0.019062 | -0.023301 | 0.038325 | 0.028845 | 0.035507 | 21.730 | No |

**Table S239:** Drinks per week $\rightarrow$ Non-HDL cholesterol (3 SNPs, 0 at the stricter selection threshold)

| | | | | Exposure | | | | | | Outcome | | | | | | | |
|---|---|---|---|---|---|---|---|---|---|---|---|---|---|---|---|---|---|
| SNP | Chr | Position (bp) | EA/OA | $\hat{\gamma}_o$ | SE | $\hat{\gamma}_f$ | SE | $\hat{\gamma}_m$ | SE | $\hat{\beta}_o$ | SE | $\hat{\beta}_f$ | SE | $\hat{\beta}_m$ | SE | $F$ | Strict |
| rs1413298 | 9 | 101823373 | G/A | 0.087613 | 0.018797 | -0.107369 | 0.038385 | -0.060167 | 0.036133 | 0.008343 | 0.010991 | -0.028977 | 0.022436 | 0.003712 | 0.020855 | 21.725 | No |
| rs12282048 | 11 | 5728212 | A/G | -0.085225 | 0.018583 | 0.093631 | 0.037591 | 0.058201 | 0.034326 | -0.002706 | 0.010666 | -0.014307 | 0.021590 | 0.025812 | 0.019744 | 21.033 | No |
| rs16940040 | 18 | 44334726 | T/C | 0.139999 | 0.030033 | -0.159983 | 0.061814 | -0.121370 | 0.057792 | -0.025408 | 0.017387 | -0.009654 | 0.035355 | 0.056519 | 0.032839 | 21.730 | No |

**Table S240:** Drinks per week $\rightarrow$ Number of children (3 SNPs, 0 at the stricter selection threshold)

| | | | | Exposure | | | | | | Outcome | | | | | | | |
|---|---|---|---|---|---|---|---|---|---|---|---|---|---|---|---|---|---|
| SNP | Chr | Position (bp) | EA/OA | $\hat{\gamma}_o$ | SE | $\hat{\gamma}_f$ | SE | $\hat{\gamma}_m$ | SE | $\hat{\beta}_o$ | SE | $\hat{\beta}_f$ | SE | $\hat{\beta}_m$ | SE | $F$ | Strict |
| rs1413298 | 9 | 101823373 | G/A | 0.087613 | 0.018797 | -0.107369 | 0.038385 | -0.060167 | 0.036133 | 0.001590 | 0.010756 | -0.001898 | 0.021815 | 0.002016 | 0.020271 | 21.725 | No |
| rs12282048 | 11 | 5728212 | A/G | -0.085225 | 0.018583 | 0.093631 | 0.037591 | 0.058201 | 0.034326 | 0.018957 | 0.010528 | -0.043757 | 0.021110 | 0.015899 | 0.019192 | 21.033 | No |
| rs16940040 | 18 | 44334726 | T/C | 0.139999 | 0.030033 | -0.159983 | 0.061814 | -0.121370 | 0.057792 | -0.020200 | 0.017030 | 0.053220 | 0.034609 | -0.008736 | 0.032124 | 21.730 | No |

**Table S241:** Drinks per week $\rightarrow$ Self-rated health (3 SNPs, 0 at the stricter selection threshold)

| | | | | Exposure | | | | | | Outcome | | | | | | | |
|---|---|---|---|---|---|---|---|---|---|---|---|---|---|---|---|---|---|
| SNP | Chr | Position (bp) | EA/OA | $\hat{\gamma}_o$ | SE | $\hat{\gamma}_f$ | SE | $\hat{\gamma}_m$ | SE | $\hat{\beta}_o$ | SE | $\hat{\beta}_f$ | SE | $\hat{\beta}_m$ | SE | $F$ | Strict |
| rs1413298 | 9 | 101823373 | G/A | 0.087613 | 0.018797 | -0.107369 | 0.038385 | -0.060167 | 0.036133 | -0.004703 | 0.010809 | 0.035583 | 0.021880 | -0.031103 | 0.020331 | 21.725 | No |
| rs12282048 | 11 | 5728212 | A/G | -0.085225 | 0.018583 | 0.093631 | 0.037591 | 0.058201 | 0.034326 | -0.002996 | 0.010558 | 0.007746 | 0.021143 | 0.000358 | 0.019235 | 21.033 | No |
| rs16940040 | 18 | 44334726 | T/C | 0.139999 | 0.030033 | -0.159983 | 0.061814 | -0.121370 | 0.057792 | -0.013203 | 0.017108 | -0.017914 | 0.034705 | 0.044325 | 0.032210 | 21.730 | No |

**Table S242:** Drinks per week → Subjective well-being (3 SNPs, 0 at the stricter selection threshold)

| | | | | Exposure | | | | | | Outcome | | | | | | | |
| --- | --- | --- | --- | --- | --- | --- | --- | --- | --- | --- | --- | --- | --- | --- | --- | --- | --- |
| SNP | Chr | Position (bp) | EA/OA | $\hat{\gamma}_o$ | SE | $\hat{\gamma}_f$ | SE | $\hat{\gamma}_m$ | SE | $\hat{\beta}_o$ | SE | $\hat{\beta}_f$ | SE | $\hat{\beta}_m$ | SE | $F$ | Strict |
| rs1413298 | 9 | 101823373 | G/A | 0.087613 | 0.018797 | -0.107369 | 0.038385 | -0.060167 | 0.036133 | 0.017019 | 0.017401 | -0.023560 | 0.034962 | -0.010599 | 0.032902 | 21.725 | No |
| rs12282048 | 11 | 5728212 | A/G | -0.085225 | 0.018583 | 0.093631 | 0.037591 | 0.058201 | 0.034326 | -0.020633 | 0.017073 | 0.015287 | 0.033757 | 0.016398 | 0.031166 | 21.033 | No |
| rs16940040 | 18 | 44334726 | T/C | 0.139999 | 0.030033 | -0.159983 | 0.061814 | -0.121370 | 0.057792 | 0.024041 | 0.027700 | -0.121531 | 0.055610 | 0.073989 | 0.051850 | 21.730 | No |

**Table S243:** Drinks per week → Systolic blood pressure (3 SNPs, 0 at the stricter selection threshold)

| | | | | Exposure | | | | | | Outcome | | | | | | | |
| --- | --- | --- | --- | --- | --- | --- | --- | --- | --- | --- | --- | --- | --- | --- | --- | --- | --- |
| SNP | Chr | Position (bp) | EA/OA | $\hat{\gamma}_o$ | SE | $\hat{\gamma}_f$ | SE | $\hat{\gamma}_m$ | SE | $\hat{\beta}_o$ | SE | $\hat{\beta}_f$ | SE | $\hat{\beta}_m$ | SE | $F$ | Strict |
| rs1413298 | 9 | 101823373 | G/A | 0.087613 | 0.018797 | -0.107369 | 0.038385 | -0.060167 | 0.036133 | -0.013808 | 0.010799 | 0.015901 | 0.021996 | 0.014767 | 0.020453 | 21.725 | No |
| rs12282048 | 11 | 5728212 | A/G | -0.085225 | 0.018583 | 0.093631 | 0.037591 | 0.058201 | 0.034326 | -0.031313 | 0.010507 | 0.013732 | 0.021208 | 0.038555 | 0.019331 | 21.033 | No |
| rs16940040 | 18 | 44334726 | T/C | 0.139999 | 0.030033 | -0.159983 | 0.061814 | -0.121370 | 0.057792 | 0.045720 | 0.017106 | -0.042666 | 0.034912 | -0.046741 | 0.032411 | 21.730 | No |

### Eczema

**Table S244:** Eczema → Age at first birth (10 SNPs, 0 at the stricter selection threshold)

| | | | | Exposure | | | | | | Outcome | | | | | | | |
|---|---|---|---|---|---|---|---|---|---|---|---|---|---|---|---|---|---|
| SNP | Chr | Position (bp) | EA/OA | $\hat{\gamma}_o$ | SE | $\hat{\gamma}_f$ | SE | $\hat{\gamma}_m$ | SE | $\hat{\beta}_o$ | SE | $\hat{\beta}_f$ | SE | $\hat{\beta}_m$ | SE | $F$ | Strict |
| rs114148385 | 1 | 42622942 | A/G | -0.015987 | 0.003490 | 0.017689 | 0.007105 | 0.015555 | 0.006595 | 0.014315 | 0.028824 | -0.051535 | 0.063960 | -0.002401 | 0.059734 | 20.984 | No |
| rs115430819 | 1 | 66568162 | A/G | -0.025292 | 0.005424 | 0.028576 | 0.010939 | 0.025259 | 0.010110 | 0.050115 | 0.044829 | -0.184933 | 0.093110 | 0.102992 | 0.086019 | 21.743 | No |
| rs2410886 | 3 | 194662301 | T/C | -0.015789 | 0.003104 | 0.015078 | 0.006345 | 0.015272 | 0.005846 | -0.022643 | 0.025367 | 0.016568 | 0.054505 | 0.033815 | 0.051095 | 25.874 | No |
| rs4140810 | 5 | 161484328 | C/T | -0.021249 | 0.004560 | 0.009333 | 0.009150 | 0.028519 | 0.008635 | -0.003710 | 0.037980 | -0.097459 | 0.079783 | 0.119268 | 0.074270 | 21.714 | No |
| rs16885329 | 7 | 81602019 | C/T | -0.014722 | 0.003206 | 0.021971 | 0.006478 | 0.006841 | 0.005996 | 0.025288 | 0.026605 | 0.040528 | 0.057640 | -0.095921 | 0.053144 | 21.087 | No |
| rs7898416 | 10 | 83700161 | G/A | -0.018167 | 0.003622 | 0.027434 | 0.007258 | 0.008419 | 0.006763 | 0.010232 | 0.030085 | 0.028771 | 0.062529 | -0.055435 | 0.059285 | 25.158 | No |
| rs191292222 | 12 | 63891878 | T/A | -0.022526 | 0.004813 | 0.016832 | 0.009392 | 0.025495 | 0.008517 | -0.015316 | 0.039596 | -0.007159 | 0.083673 | 0.026715 | 0.077826 | 21.905 | No |
| rs7996764 | 13 | 44977216 | C/T | 0.020456 | 0.004078 | -0.017272 | 0.008272 | -0.021219 | 0.007698 | 0.026762 | 0.034112 | 0.079015 | 0.071826 | -0.089491 | 0.066116 | 25.162 | No |
| rs190319 | 16 | 57935085 | C/T | 0.012842 | 0.002780 | -0.012093 | 0.005533 | -0.012826 | 0.005162 | 0.020466 | 0.022982 | -0.106025 | 0.049870 | 0.070427 | 0.046314 | 21.339 | No |
| rs2232864 | 22 | 24895952 | T/C | -0.037704 | 0.008113 | 0.047794 | 0.015810 | 0.024215 | 0.014277 | -0.106493 | 0.067251 | 0.229727 | 0.140099 | -0.021340 | 0.129892 | 21.598 | No |

**Table S245:** Eczema → Age at menarche (10 SNPs, 0 at the stricter selection threshold)

| | | | | Exposure | | | | | | Outcome | | | | | | | |
|---|---|---|---|---|---|---|---|---|---|---|---|---|---|---|---|---|---|
| SNP | Chr | Position (bp) | EA/OA | $\hat{\gamma}_o$ | SE | $\hat{\gamma}_f$ | SE | $\hat{\gamma}_m$ | SE | $\hat{\beta}_o$ | SE | $\hat{\beta}_f$ | SE | $\hat{\beta}_m$ | SE | $F$ | Strict |
| rs114148385 | 1 | 42622942 | A/G | -0.015987 | 0.003490 | 0.017689 | 0.007105 | 0.015555 | 0.006595 | 0.000188 | 0.024895 | 0.069048 | 0.051918 | -0.078770 | 0.047770 | 20.984 | No |
| rs115430819 | 1 | 66568162 | A/G | -0.025292 | 0.005424 | 0.028576 | 0.010939 | 0.025259 | 0.010110 | -0.064877 | 0.038998 | 0.156287 | 0.077544 | -0.048857 | 0.071201 | 21.743 | No |
| rs2410886 | 3 | 194662301 | T/C | -0.015789 | 0.003104 | 0.015078 | 0.006345 | 0.015272 | 0.005846 | 0.008606 | 0.021828 | -0.094189 | 0.044609 | 0.062098 | 0.040802 | 25.874 | No |
| rs4140810 | 5 | 161484328 | C/T | -0.021249 | 0.004560 | 0.009333 | 0.009150 | 0.028519 | 0.008635 | -0.060346 | 0.032394 | 0.124847 | 0.065049 | -0.008471 | 0.060661 | 21.714 | No |
| rs16885329 | 7 | 81602019 | C/T | -0.014722 | 0.003206 | 0.021971 | 0.006478 | 0.006841 | 0.005996 | 0.031916 | 0.022739 | -0.012292 | 0.046350 | -0.049884 | 0.042455 | 21.087 | No |
| rs7898416 | 10 | 83700161 | G/A | -0.018167 | 0.003622 | 0.027434 | 0.007258 | 0.008419 | 0.006763 | -0.019750 | 0.025776 | 0.001550 | 0.050623 | 0.045805 | 0.047666 | 25.158 | No |
| rs191292222 | 12 | 63891878 | T/A | -0.022526 | 0.004813 | 0.016832 | 0.009392 | 0.025495 | 0.008517 | 0.051425 | 0.033715 | -0.034799 | 0.066717 | -0.047548 | 0.060685 | 21.905 | No |
| rs7996764 | 13 | 44977216 | C/T | 0.020456 | 0.004078 | -0.017272 | 0.008272 | -0.021219 | 0.007698 | -0.025882 | 0.029457 | -0.002471 | 0.060539 | 0.088167 | 0.055712 | 25.162 | No |
| rs190319 | 16 | 57935085 | C/T | 0.012842 | 0.002780 | -0.012093 | 0.005533 | -0.012826 | 0.005162 | 0.004725 | 0.019792 | 0.026568 | 0.039989 | -0.043817 | 0.036905 | 21.339 | No |
| rs2232864 | 22 | 24895952 | T/C | -0.037704 | 0.008113 | 0.047794 | 0.015810 | 0.024215 | 0.014277 | -0.021933 | 0.056689 | 0.019118 | 0.109786 | 0.010457 | 0.102710 | 21.598 | No |

**Table S246:** Eczema → Asthma (10 SNPs, 0 at the stricter selection threshold)

| | | | | Exposure | | | | | | Outcome | | | | | | | |
|---|---|---|---|---|---|---|---|---|---|---|---|---|---|---|---|---|---|
| SNP | Chr | Position (bp) | EA/OA | $\hat{\gamma}_o$ | SE | $\hat{\gamma}_f$ | SE | $\hat{\gamma}_m$ | SE | $\hat{\beta}_o$ | SE | $\hat{\beta}_f$ | SE | $\hat{\beta}_m$ | SE | $F$ | Strict |
| rs114148385 | 1 | 42622942 | A/G | -0.015987 | 0.003490 | 0.017689 | 0.007105 | 0.015555 | 0.006595 | 0.004432 | 0.007060 | 0.005035 | 0.014412 | -0.011439 | 0.013390 | 20.984 | No |
| rs115430819 | 1 | 66568162 | A/G | -0.025292 | 0.005424 | 0.028576 | 0.010939 | 0.025259 | 0.010110 | -0.001840 | 0.010951 | 0.004164 | 0.022051 | -0.004943 | 0.020412 | 21.743 | No |
| rs2410886 | 3 | 194662301 | T/C | -0.015789 | 0.003104 | 0.015078 | 0.006345 | 0.015272 | 0.005846 | 0.000878 | 0.006222 | 0.014714 | 0.012628 | -0.016464 | 0.011656 | 25.874 | No |
| rs4140810 | 5 | 161484328 | C/T | -0.021249 | 0.004560 | 0.009333 | 0.009150 | 0.028519 | 0.008635 | -0.002421 | 0.009157 | -0.033859 | 0.018461 | 0.040170 | 0.017349 | 21.714 | No |
| rs16885329 | 7 | 81602019 | C/T | -0.014722 | 0.003206 | 0.021971 | 0.006478 | 0.006841 | 0.005996 | -0.003334 | 0.006461 | 0.021832 | 0.013046 | -0.018188 | 0.012126 | 21.087 | No |
| rs7898416 | 10 | 83700161 | G/A | -0.018167 | 0.003622 | 0.027434 | 0.007258 | 0.008419 | 0.006763 | 0.005778 | 0.007298 | -0.000317 | 0.014507 | -0.008466 | 0.013561 | 25.158 | No |
| rs191292222 | 12 | 63891878 | T/A | -0.022526 | 0.004813 | 0.016832 | 0.009392 | 0.025495 | 0.008517 | -0.002766 | 0.009644 | -0.004274 | 0.018857 | 0.008926 | 0.017167 | 21.905 | No |
| rs7996764 | 13 | 44977216 | C/T | 0.020456 | 0.004078 | -0.017272 | 0.008272 | -0.021219 | 0.007698 | 0.012009 | 0.008227 | -0.002333 | 0.016748 | -0.019476 | 0.015658 | 25.162 | No |
| rs190319 | 16 | 57935085 | C/T | 0.012842 | 0.002780 | -0.012093 | 0.005533 | -0.012826 | 0.005162 | -0.003895 | 0.005583 | 0.005513 | 0.011209 | 0.000376 | 0.010429 | 21.339 | No |
| rs2232864 | 22 | 24895952 | T/C | -0.037704 | 0.008113 | 0.047794 | 0.015810 | 0.024215 | 0.014277 | 0.009888 | 0.016107 | -0.025672 | 0.031638 | -0.010969 | 0.028766 | 21.598 | No |

**Table S247:** Eczema → BMI (10 SNPs, 0 at the stricter selection threshold)

| | | | | Exposure | | | | | | Outcome | | | | | | | |
|---|---|---|---|---|---|---|---|---|---|---|---|---|---|---|---|---|---|
| SNP | Chr | Position (bp) | EA/OA | $\hat{\gamma}_o$ | SE | $\hat{\gamma}_f$ | SE | $\hat{\gamma}_m$ | SE | $\hat{\beta}_o$ | SE | $\hat{\beta}_f$ | SE | $\hat{\beta}_m$ | SE | $F$ | Strict |
| rs114148385 | 1 | 42622942 | A/G | -0.015987 | 0.003490 | 0.017689 | 0.007105 | 0.015555 | 0.006595 | -0.008839 | 0.018327 | 0.017124 | 0.037668 | 0.009349 | 0.035070 | 20.984 | No |
| rs115430819 | 1 | 66568162 | A/G | -0.025292 | 0.005424 | 0.028576 | 0.010939 | 0.025259 | 0.010110 | 0.044342 | 0.028422 | -0.099572 | 0.057833 | 0.004753 | 0.053622 | 21.743 | No |
| rs2410886 | 3 | 194662301 | T/C | -0.015789 | 0.003104 | 0.015078 | 0.006345 | 0.015272 | 0.005846 | -0.011892 | 0.016086 | 0.076857 | 0.032912 | -0.048952 | 0.030424 | 25.874 | No |
| rs4140810 | 5 | 161484328 | C/T | -0.021249 | 0.004560 | 0.009333 | 0.009150 | 0.028519 | 0.008635 | -0.027995 | 0.023717 | -0.018684 | 0.048178 | 0.079319 | 0.045375 | 21.714 | No |
| rs16885329 | 7 | 81602019 | C/T | -0.014722 | 0.003206 | 0.021971 | 0.006478 | 0.006841 | 0.005996 | -0.016997 | 0.016673 | 0.019543 | 0.034032 | 0.015715 | 0.031680 | 21.087 | No |
| rs7898416 | 10 | 83700161 | G/A | -0.018167 | 0.003622 | 0.027434 | 0.007258 | 0.008419 | 0.006763 | 0.032169 | 0.018933 | -0.052477 | 0.037846 | 0.005639 | 0.035465 | 25.158 | No |
| rs191292222 | 12 | 63891878 | T/A | -0.022526 | 0.004813 | 0.016832 | 0.009392 | 0.025495 | 0.008517 | 0.013127 | 0.025012 | 0.002154 | 0.049515 | -0.046854 | 0.045031 | 21.905 | No |
| rs7996764 | 13 | 44977216 | C/T | 0.020456 | 0.004078 | -0.017272 | 0.008272 | -0.021219 | 0.007698 | 0.036371 | 0.021420 | -0.016036 | 0.043756 | -0.060995 | 0.041028 | 25.162 | No |
| rs190319 | 16 | 57935085 | C/T | 0.012842 | 0.002780 | -0.012093 | 0.005533 | -0.012826 | 0.005162 | -0.001441 | 0.014524 | 0.007415 | 0.029322 | -0.009425 | 0.027268 | 21.339 | No |
| rs2232864 | 22 | 24895952 | T/C | -0.037704 | 0.008113 | 0.047794 | 0.015810 | 0.024215 | 0.014277 | 0.024767 | 0.041969 | -0.105119 | 0.083310 | 0.036601 | 0.076306 | 21.598 | No |

**Table S248:** Eczema → Cigarettes per day (10 SNPs, 0 at the stricter selection threshold)

| | | | | Exposure | | | | | | Outcome | | | | | | | |
|---|---|---|---|---|---|---|---|---|---|---|---|---|---|---|---|---|---|
| SNP | Chr | Position (bp) | EA/OA | $\hat{\gamma}_o$ | SE | $\hat{\gamma}_f$ | SE | $\hat{\gamma}_m$ | SE | $\hat{\beta}_o$ | SE | $\hat{\beta}_f$ | SE | $\hat{\beta}_m$ | SE | $F$ | Strict |
| rs114148385 | 1 | 42622942 | A/G | -0.015987 | 0.003490 | 0.017689 | 0.007105 | 0.015555 | 0.006595 | -0.011446 | 0.033485 | 0.021713 | 0.072782 | 0.017148 | 0.066546 | 20.984 | No |
| rs115430819 | 1 | 66568162 | A/G | -0.025292 | 0.005424 | 0.028576 | 0.010939 | 0.025259 | 0.010110 | -0.072402 | 0.053133 | 0.087360 | 0.116336 | 0.050945 | 0.113076 | 21.743 | No |
| rs2410886 | 3 | 194662301 | T/C | -0.015789 | 0.003104 | 0.015078 | 0.006345 | 0.015272 | 0.005846 | 0.030829 | 0.030544 | -0.002645 | 0.064289 | -0.068632 | 0.059953 | 25.874 | No |
| rs4140810 | 5 | 161484328 | C/T | -0.021249 | 0.004560 | 0.009333 | 0.009150 | 0.028519 | 0.008635 | 0.008173 | 0.044134 | 0.150423 | 0.098649 | -0.145347 | 0.092421 | 21.714 | No |
| rs16885329 | 7 | 81602019 | C/T | -0.014722 | 0.003206 | 0.021971 | 0.006478 | 0.006841 | 0.005996 | -0.011886 | 0.031485 | 0.067074 | 0.066505 | -0.063884 | 0.061149 | 21.087 | No |
| rs7898416 | 10 | 83700161 | G/A | -0.018167 | 0.003622 | 0.027434 | 0.007258 | 0.008419 | 0.006763 | -0.017652 | 0.034919 | 0.142277 | 0.076654 | -0.114427 | 0.071365 | 25.158 | No |
| rs191292222 | 12 | 63891878 | T/A | -0.022526 | 0.004813 | 0.016832 | 0.009392 | 0.025495 | 0.008517 | -0.011199 | 0.046858 | 0.099267 | 0.096492 | -0.080194 | 0.086100 | 21.905 | No |
| rs7996764 | 13 | 44977216 | C/T | 0.020456 | 0.004078 | -0.017272 | 0.008272 | -0.021219 | 0.007698 | 0.081671 | 0.039004 | -0.078063 | 0.081339 | -0.094349 | 0.077241 | 25.162 | No |
| rs190319 | 16 | 57935085 | C/T | 0.012842 | 0.002780 | -0.012093 | 0.005533 | -0.012826 | 0.005162 | 0.016019 | 0.027074 | -0.029835 | 0.057345 | 0.005548 | 0.053356 | 21.339 | No |
| rs2232864 | 22 | 24895952 | T/C | -0.037704 | 0.008113 | 0.047794 | 0.015810 | 0.024215 | 0.014277 | 0.071625 | 0.076214 | -0.019113 | 0.158187 | -0.087479 | 0.143933 | 21.598 | No |

**Table S249:** Eczema → Cognitive performance (10 SNPs, 0 at the stricter selection threshold)

| | | | | Exposure | | | | | | Outcome | | | | | | | |
|---|---|---|---|---|---|---|---|---|---|---|---|---|---|---|---|---|---|
| SNP | Chr | Position (bp) | EA/OA | $\hat{\gamma}_o$ | SE | $\hat{\gamma}_f$ | SE | $\hat{\gamma}_m$ | SE | $\hat{\beta}_o$ | SE | $\hat{\beta}_f$ | SE | $\hat{\beta}_m$ | SE | $F$ | Strict |
| rs114148385 | 1 | 42622942 | A/G | -0.015987 | 0.003490 | 0.017689 | 0.007105 | 0.015555 | 0.006595 | 0.007722 | 0.029780 | -0.070419 | 0.060781 | 0.047646 | 0.057259 | 20.984 | No |
| rs115430819 | 1 | 66568162 | A/G | -0.025292 | 0.005424 | 0.028576 | 0.010939 | 0.025259 | 0.010110 | -0.043924 | 0.045685 | 0.078546 | 0.089386 | 0.051521 | 0.081885 | 21.743 | No |
| rs2410886 | 3 | 194662301 | T/C | -0.015789 | 0.003104 | 0.015078 | 0.006345 | 0.015272 | 0.005846 | -0.042665 | 0.025623 | 0.063886 | 0.051677 | 0.016541 | 0.047355 | 25.874 | No |
| rs4140810 | 5 | 161484328 | C/T | -0.021249 | 0.004560 | 0.009333 | 0.009150 | 0.028519 | 0.008635 | 0.021477 | 0.038832 | 0.026300 | 0.076910 | -0.024184 | 0.070578 | 21.714 | No |
| rs16885329 | 7 | 81602019 | C/T | -0.014722 | 0.003206 | 0.021971 | 0.006478 | 0.006841 | 0.005996 | 0.019427 | 0.026748 | -0.015987 | 0.053520 | -0.015469 | 0.050633 | 21.087 | No |
| rs7898416 | 10 | 83700161 | G/A | -0.018167 | 0.003622 | 0.027434 | 0.007258 | 0.008419 | 0.006763 | -0.034808 | 0.030440 | -0.027247 | 0.060207 | 0.071027 | 0.056587 | 25.158 | No |
| rs191292222 | 12 | 63891878 | T/A | -0.022526 | 0.004813 | 0.016832 | 0.009392 | 0.025495 | 0.008517 | -0.014914 | 0.040012 | -0.063901 | 0.077419 | 0.104249 | 0.073670 | 21.905 | No |
| rs7996764 | 13 | 44977216 | C/T | 0.020456 | 0.004078 | -0.017272 | 0.008272 | -0.021219 | 0.007698 | -0.011344 | 0.035072 | 0.065809 | 0.068831 | -0.052423 | 0.064651 | 25.162 | No |
| rs190319 | 16 | 57935085 | C/T | 0.012842 | 0.002780 | -0.012093 | 0.005533 | -0.012826 | 0.005162 | 0.063827 | 0.023344 | -0.119604 | 0.047284 | 0.000504 | 0.043917 | 21.339 | No |
| rs2232864 | 22 | 24895952 | T/C | -0.037704 | 0.008113 | 0.047794 | 0.015810 | 0.024215 | 0.014277 | -0.010411 | 0.069544 | -0.049075 | 0.131852 | 0.038680 | 0.121196 | 21.598 | No |

**Table S250:** Eczema → Depressive symptoms (10 SNPs, 0 at the stricter selection threshold)

| | | | | Exposure | | | | | | Outcome | | | | | | | |
|---|---|---|---|---|---|---|---|---|---|---|---|---|---|---|---|---|---|
| SNP | Chr | Position (bp) | EA/OA | $\hat{\gamma}_o$ | SE | $\hat{\gamma}_f$ | SE | $\hat{\gamma}_m$ | SE | $\hat{\beta}_o$ | SE | $\hat{\beta}_f$ | SE | $\hat{\beta}_m$ | SE | $F$ | Strict |
| rs114148385 | 1 | 42622942 | A/G | -0.015987 | 0.003490 | 0.017689 | 0.007105 | 0.015555 | 0.006595 | -0.030599 | 0.019575 | 0.086497 | 0.040128 | -0.027687 | 0.037380 | 20.984 | No |
| rs115430819 | 1 | 66568162 | A/G | -0.025292 | 0.005424 | 0.028576 | 0.010939 | 0.025259 | 0.010110 | -0.013364 | 0.030427 | 0.065403 | 0.061412 | -0.070306 | 0.056407 | 21.743 | No |
| rs2410886 | 3 | 194662301 | T/C | -0.015789 | 0.003104 | 0.015078 | 0.006345 | 0.015272 | 0.005846 | -0.017843 | 0.017351 | 0.056964 | 0.035145 | -0.026698 | 0.032414 | 25.874 | No |
| rs4140810 | 5 | 161484328 | C/T | -0.021249 | 0.004560 | 0.009333 | 0.009150 | 0.028519 | 0.008635 | -0.002461 | 0.025338 | -0.000399 | 0.051332 | -0.002640 | 0.048156 | 21.714 | No |
| rs16885329 | 7 | 81602019 | C/T | -0.014722 | 0.003206 | 0.021971 | 0.006478 | 0.006841 | 0.005996 | 0.011502 | 0.017907 | -0.028391 | 0.036230 | 0.002085 | 0.033756 | 21.087 | No |
| rs7898416 | 10 | 83700161 | G/A | -0.018167 | 0.003622 | 0.027434 | 0.007258 | 0.008419 | 0.006763 | -0.002529 | 0.020301 | 0.009332 | 0.040280 | 0.001587 | 0.037736 | 25.158 | No |
| rs191292222 | 12 | 63891878 | T/A | -0.022526 | 0.004813 | 0.016832 | 0.009392 | 0.025495 | 0.008517 | 0.006459 | 0.026741 | -0.021218 | 0.052381 | 0.022349 | 0.047739 | 21.905 | No |
| rs7996764 | 13 | 44977216 | C/T | 0.020456 | 0.004078 | -0.017272 | 0.008272 | -0.021219 | 0.007698 | 0.003814 | 0.022887 | -0.032094 | 0.046802 | 0.027540 | 0.043564 | 25.162 | No |
| rs190319 | 16 | 57935085 | C/T | 0.012842 | 0.002780 | -0.012093 | 0.005533 | -0.012826 | 0.005162 | 0.008591 | 0.015561 | 0.027944 | 0.031133 | -0.053387 | 0.028964 | 21.339 | No |
| rs2232864 | 22 | 24895952 | T/C | -0.037704 | 0.008113 | 0.047794 | 0.015810 | 0.024215 | 0.014277 | -0.046937 | 0.044765 | 0.136880 | 0.087644 | -0.048720 | 0.080362 | 21.598 | No |

**Table S251:** Eczema → Diastolic blood pressure (10 SNPs, 0 at the stricter selection threshold)

| | | | | Exposure | | | | | | Outcome | | | | | | | |
|---|---|---|---|---|---|---|---|---|---|---|---|---|---|---|---|---|---|
| SNP | Chr | Position (bp) | EA/OA | $\hat{\gamma}_o$ | SE | $\hat{\gamma}_f$ | SE | $\hat{\gamma}_m$ | SE | $\hat{\beta}_o$ | SE | $\hat{\beta}_f$ | SE | $\hat{\beta}_m$ | SE | $F$ | Strict |
| rs114148385 | 1 | 42622942 | A/G | -0.015987 | 0.003490 | 0.017689 | 0.007105 | 0.015555 | 0.006595 | -0.021130 | 0.018967 | -0.016676 | 0.039097 | 0.058298 | 0.036430 | 20.984 | No |
| rs115430819 | 1 | 66568162 | A/G | -0.025292 | 0.005424 | 0.028576 | 0.010939 | 0.025259 | 0.010110 | 0.038488 | 0.029415 | -0.076554 | 0.059893 | -0.011499 | 0.055429 | 21.743 | No |
| rs2410886 | 3 | 194662301 | T/C | -0.015789 | 0.003104 | 0.015078 | 0.006345 | 0.015272 | 0.005846 | -0.017717 | 0.016638 | 0.029188 | 0.034171 | -0.001867 | 0.031591 | 25.874 | No |
| rs4140810 | 5 | 161484328 | C/T | -0.021249 | 0.004560 | 0.009333 | 0.009150 | 0.028519 | 0.008635 | 0.024537 | 0.024588 | -0.106790 | 0.050077 | 0.054291 | 0.047140 | 21.714 | No |
| rs16885329 | 7 | 81602019 | C/T | -0.014722 | 0.003206 | 0.021971 | 0.006478 | 0.006841 | 0.005996 | -0.017851 | 0.017283 | 0.082045 | 0.035273 | -0.049326 | 0.032832 | 21.087 | No |
| rs7898416 | 10 | 83700161 | G/A | -0.018167 | 0.003622 | 0.027434 | 0.007258 | 0.008419 | 0.006763 | 0.006253 | 0.019556 | -0.012460 | 0.039261 | -0.011518 | 0.036768 | 25.158 | No |
| rs191292222 | 12 | 63891878 | T/A | -0.022526 | 0.004813 | 0.016832 | 0.009392 | 0.025495 | 0.008517 | 0.024236 | 0.025886 | -0.000481 | 0.051101 | -0.045784 | 0.046655 | 21.905 | No |
| rs7996764 | 13 | 44977216 | C/T | 0.020456 | 0.004078 | -0.017272 | 0.008272 | -0.021219 | 0.007698 | 0.007061 | 0.022085 | 0.026277 | 0.045397 | -0.035576 | 0.042469 | 25.162 | No |
| rs190319 | 16 | 57935085 | C/T | 0.012842 | 0.002780 | -0.012093 | 0.005533 | -0.012826 | 0.005162 | -0.010280 | 0.014988 | 0.011027 | 0.030394 | 0.004984 | 0.028291 | 21.339 | No |
| rs2232864 | 22 | 24895952 | T/C | -0.037704 | 0.008113 | 0.047794 | 0.015810 | 0.024215 | 0.014277 | -0.009599 | 0.043300 | -0.025199 | 0.085674 | 0.038459 | 0.078202 | 21.598 | No |

**Table S252:** Eczema → Drinks per week (10 SNPs, 0 at the stricter selection threshold)

| | | | | Exposure | | | | | | Outcome | | | | | | | |
|---|---|---|---|---|---|---|---|---|---|---|---|---|---|---|---|---|---|
| SNP | Chr | Position (bp) | EA/OA | $\hat{\gamma}_o$ | SE | $\hat{\gamma}_f$ | SE | $\hat{\gamma}_m$ | SE | $\hat{\beta}_o$ | SE | $\hat{\beta}_f$ | SE | $\hat{\beta}_m$ | SE | $F$ | Strict |
| rs114148385 | 1 | 42622942 | A/G | -0.015987 | 0.003490 | 0.017689 | 0.007105 | 0.015555 | 0.006595 | -0.078587 | 0.033520 | 0.067568 | 0.068169 | 0.073839 | 0.063181 | 20.984 | No |
| rs115430819 | 1 | 66568162 | A/G | -0.025292 | 0.005424 | 0.028576 | 0.010939 | 0.025259 | 0.010110 | -0.002770 | 0.053298 | 0.077742 | 0.103090 | -0.048293 | 0.096315 | 21.743 | No |
| rs2410886 | 3 | 194662301 | T/C | -0.015789 | 0.003104 | 0.015078 | 0.006345 | 0.015272 | 0.005846 | 0.029234 | 0.029408 | -0.056903 | 0.061301 | 0.014723 | 0.056031 | 25.874 | No |
| rs4140810 | 5 | 161484328 | C/T | -0.021249 | 0.004560 | 0.009333 | 0.009150 | 0.028519 | 0.008635 | -0.039151 | 0.042740 | 0.004407 | 0.091175 | 0.061267 | 0.084323 | 21.714 | No |
| rs16885329 | 7 | 81602019 | C/T | -0.014722 | 0.003206 | 0.021971 | 0.006478 | 0.006841 | 0.005996 | 0.002795 | 0.030843 | 0.014896 | 0.060127 | -0.024749 | 0.058220 | 21.087 | No |
| rs7898416 | 10 | 83700161 | G/A | -0.018167 | 0.003622 | 0.027434 | 0.007258 | 0.008419 | 0.006763 | -0.029817 | 0.034156 | 0.034942 | 0.068286 | 0.045104 | 0.065478 | 25.158 | No |
| rs191292222 | 12 | 63891878 | T/A | -0.022526 | 0.004813 | 0.016832 | 0.009392 | 0.025495 | 0.008517 | 0.046839 | 0.045116 | -0.099066 | 0.086601 | 0.010539 | 0.078715 | 21.905 | No |
| rs7996764 | 13 | 44977216 | C/T | 0.020456 | 0.004078 | -0.017272 | 0.008272 | -0.021219 | 0.007698 | 0.013521 | 0.039988 | -0.089882 | 0.083268 | 0.089896 | 0.078195 | 25.162 | No |
| rs190319 | 16 | 57935085 | C/T | 0.012842 | 0.002780 | -0.012093 | 0.005533 | -0.012826 | 0.005162 | 0.023053 | 0.026449 | -0.098302 | 0.053368 | 0.042248 | 0.049279 | 21.339 | No |
| rs2232864 | 22 | 24895952 | T/C | -0.037704 | 0.008113 | 0.047794 | 0.015810 | 0.024215 | 0.014277 | -0.000333 | 0.076804 | 0.021272 | 0.155928 | 0.016187 | 0.146794 | 21.598 | No |

**Table S253:** Eczema → Educational attainment (10 SNPs, 0 at the stricter selection threshold)

| | | | | Exposure | | | | | | Outcome | | | | | | | |
|---|---|---|---|---|---|---|---|---|---|---|---|---|---|---|---|---|---|
| SNP | Chr | Position (bp) | EA/OA | $\hat{\gamma}_o$ | SE | $\hat{\gamma}_f$ | SE | $\hat{\gamma}_m$ | SE | $\hat{\beta}_o$ | SE | $\hat{\beta}_f$ | SE | $\hat{\beta}_m$ | SE | $F$ | Strict |
| rs114148385 | 1 | 42622942 | A/G | -0.015987 | 0.003490 | 0.017689 | 0.007105 | 0.015555 | 0.006595 | -0.022174 | 0.017422 | 0.040167 | 0.035341 | -0.022889 | 0.032982 | 20.984 | No |
| rs115430819 | 1 | 66568162 | A/G | -0.025292 | 0.005424 | 0.028576 | 0.010939 | 0.025259 | 0.010110 | -0.004802 | 0.027071 | -0.080338 | 0.054305 | 0.115003 | 0.050493 | 21.743 | No |
| rs2410886 | 3 | 194662301 | T/C | -0.015789 | 0.003104 | 0.015078 | 0.006345 | 0.015272 | 0.005846 | 0.001225 | 0.015224 | 0.007030 | 0.030846 | 0.000736 | 0.028588 | 25.874 | No |
| rs4140810 | 5 | 161484328 | C/T | -0.021249 | 0.004560 | 0.009333 | 0.009150 | 0.028519 | 0.008635 | -0.005955 | 0.022540 | 0.036570 | 0.045208 | -0.017214 | 0.042554 | 21.714 | No |
| rs16885329 | 7 | 81602019 | C/T | -0.014722 | 0.003206 | 0.021971 | 0.006478 | 0.006841 | 0.005996 | 0.014661 | 0.015825 | 0.035171 | 0.031926 | -0.065333 | 0.029793 | 21.087 | No |
| rs7898416 | 10 | 83700161 | G/A | -0.018167 | 0.003622 | 0.027434 | 0.007258 | 0.008419 | 0.006763 | -0.008211 | 0.017947 | 0.028971 | 0.035415 | -0.008922 | 0.033332 | 25.158 | No |
| rs191292222 | 12 | 63891878 | T/A | -0.022526 | 0.004813 | 0.016832 | 0.009392 | 0.025495 | 0.008517 | -0.020553 | 0.023765 | 0.010494 | 0.046255 | 0.009849 | 0.042283 | 21.905 | No |
| rs7996764 | 13 | 44977216 | C/T | 0.020456 | 0.004078 | -0.017272 | 0.008272 | -0.021219 | 0.007698 | 0.024116 | 0.020315 | -0.013118 | 0.041007 | -0.028209 | 0.038409 | 25.162 | No |
| rs190319 | 16 | 57935085 | C/T | 0.012842 | 0.002780 | -0.012093 | 0.005533 | -0.012826 | 0.005162 | 0.017831 | 0.013799 | -0.013152 | 0.027581 | -0.014614 | 0.025680 | 21.339 | No |
| rs2232864 | 22 | 24895952 | T/C | -0.037704 | 0.008113 | 0.047794 | 0.015810 | 0.024215 | 0.014277 | 0.037518 | 0.039650 | -0.093878 | 0.077859 | 0.033490 | 0.070967 | 21.598 | No |

**Table S254:** Eczema $\rightarrow$ Ever smoked (10 SNPs, 0 at the stricter selection threshold)

| | | | | Exposure | | | | | | Outcome | | | | | | | |
|---|---|---|---|---|---|---|---|---|---|---|---|---|---|---|---|---|---|
| SNP | Chr | Position (bp) | EA/OA | $\hat{\gamma}_o$ | SE | $\hat{\gamma}_f$ | SE | $\hat{\gamma}_m$ | SE | $\hat{\beta}_o$ | SE | $\hat{\beta}_f$ | SE | $\hat{\beta}_m$ | SE | $F$ | Strict |
| rs114148385 | 1 | 42622942 | A/G | -0.015987 | 0.003490 | 0.017689 | 0.007105 | 0.015555 | 0.006595 | -0.011156 | 0.009300 | -0.000659 | 0.019227 | 0.015038 | 0.017871 | 20.984 | No |
| rs115430819 | 1 | 66568162 | A/G | -0.025292 | 0.005424 | 0.028576 | 0.010939 | 0.025259 | 0.010110 | 0.013634 | 0.014443 | 0.010271 | 0.029457 | -0.042030 | 0.027314 | 21.743 | No |
| rs2410886 | 3 | 194662301 | T/C | -0.015789 | 0.003104 | 0.015078 | 0.006345 | 0.015272 | 0.005846 | 0.003941 | 0.008193 | 0.018585 | 0.016807 | -0.027221 | 0.015508 | 25.874 | No |
| rs4140810 | 5 | 161484328 | C/T | -0.021249 | 0.004560 | 0.009333 | 0.009150 | 0.028519 | 0.008635 | 0.006308 | 0.012052 | -0.026268 | 0.024571 | 0.010285 | 0.023135 | 21.714 | No |
| rs16885329 | 7 | 81602019 | C/T | -0.014722 | 0.003206 | 0.021971 | 0.006478 | 0.006841 | 0.005996 | 0.006789 | 0.008494 | -0.026729 | 0.017367 | 0.008536 | 0.016156 | 21.087 | No |
| rs7898416 | 10 | 83700161 | G/A | -0.018167 | 0.003622 | 0.027434 | 0.007258 | 0.008419 | 0.006763 | -0.004715 | 0.009629 | 0.013266 | 0.019344 | -0.009173 | 0.018078 | 25.158 | No |
| rs191292222 | 12 | 63891878 | T/A | -0.022526 | 0.004813 | 0.016832 | 0.009392 | 0.025495 | 0.008517 | 0.000198 | 0.012709 | -0.051845 | 0.025176 | 0.058687 | 0.022877 | 21.905 | No |
| rs7996764 | 13 | 44977216 | C/T | 0.020456 | 0.004078 | -0.017272 | 0.008272 | -0.021219 | 0.007698 | 0.013026 | 0.010870 | 0.015536 | 0.022352 | -0.036584 | 0.020951 | 25.162 | No |
| rs190319 | 16 | 57935085 | C/T | 0.012842 | 0.002780 | -0.012093 | 0.005533 | -0.012826 | 0.005162 | -0.000148 | 0.007377 | -0.010974 | 0.014948 | 0.006693 | 0.013904 | 21.339 | No |
| rs2232864 | 22 | 24895952 | T/C | -0.037704 | 0.008113 | 0.047794 | 0.015810 | 0.024215 | 0.014277 | -0.024781 | 0.021290 | 0.038674 | 0.042161 | 0.009429 | 0.038515 | 21.598 | No |

**Table S255:** Eczema $\rightarrow$ Ever used cannabis (10 SNPs, 0 at the stricter selection threshold)

| | | | | Exposure | | | | | | Outcome | | | | | | | |
|---|---|---|---|---|---|---|---|---|---|---|---|---|---|---|---|---|---|
| SNP | Chr | Position (bp) | EA/OA | $\hat{\gamma}_o$ | SE | $\hat{\gamma}_f$ | SE | $\hat{\gamma}_m$ | SE | $\hat{\beta}_o$ | SE | $\hat{\beta}_f$ | SE | $\hat{\beta}_m$ | SE | $F$ | Strict |
| rs114148385 | 1 | 42622942 | A/G | -0.015987 | 0.003490 | 0.017689 | 0.007105 | 0.015555 | 0.006595 | 0.005815 | 0.013072 | 0.013825 | 0.026661 | -0.024504 | 0.024721 | 20.984 | No |
| rs115430819 | 1 | 66568162 | A/G | -0.025292 | 0.005424 | 0.028576 | 0.010939 | 0.025259 | 0.010110 | -0.002032 | 0.020764 | -0.019042 | 0.040311 | 0.029867 | 0.037690 | 21.743 | No |
| rs2410886 | 3 | 194662301 | T/C | -0.015789 | 0.003104 | 0.015078 | 0.006345 | 0.015272 | 0.005846 | -0.022648 | 0.011471 | 0.001505 | 0.023991 | 0.043999 | 0.021934 | 25.874 | No |
| rs4140810 | 5 | 161484328 | C/T | -0.021249 | 0.004560 | 0.009333 | 0.009150 | 0.028519 | 0.008635 | 0.007300 | 0.016674 | 0.035235 | 0.035676 | -0.057951 | 0.033006 | 21.714 | No |
| rs16885329 | 7 | 81602019 | C/T | -0.014722 | 0.003206 | 0.021971 | 0.006478 | 0.006841 | 0.005996 | 0.012853 | 0.012039 | -0.001610 | 0.023574 | -0.026329 | 0.022809 | 21.087 | No |
| rs7898416 | 10 | 83700161 | G/A | -0.018167 | 0.003622 | 0.027434 | 0.007258 | 0.008419 | 0.006763 | 0.017783 | 0.013318 | -0.034530 | 0.026741 | 0.004448 | 0.025655 | 25.158 | No |
| rs191292222 | 12 | 63891878 | T/A | -0.022526 | 0.004813 | 0.016832 | 0.009392 | 0.025495 | 0.008517 | 0.009063 | 0.017601 | -0.024238 | 0.033875 | 0.006684 | 0.030798 | 21.905 | No |
| rs7996764 | 13 | 44977216 | C/T | 0.020456 | 0.004078 | -0.017272 | 0.008272 | -0.021219 | 0.007698 | -0.016684 | 0.015596 | -0.004636 | 0.032566 | 0.026353 | 0.030597 | 25.162 | No |
| rs190319 | 16 | 57935085 | C/T | 0.012842 | 0.002780 | -0.012093 | 0.005533 | -0.012826 | 0.005162 | -0.008699 | 0.010321 | 0.032585 | 0.020917 | -0.024285 | 0.019326 | 21.339 | No |
| rs2232864 | 22 | 24895952 | T/C | -0.037704 | 0.008113 | 0.047794 | 0.015810 | 0.024215 | 0.014277 | 0.009251 | 0.029898 | 0.104234 | 0.060935 | -0.137133 | 0.057387 | 21.598 | No |

**Table S256:** Eczema $\rightarrow$ $FEV_1$ (10 SNPs, 0 at the stricter selection threshold)

| | | | | Exposure | | | | | | Outcome | | | | | | | |
|---|---|---|---|---|---|---|---|---|---|---|---|---|---|---|---|---|---|
| SNP | Chr | Position (bp) | EA/OA | $\hat{\gamma}_o$ | SE | $\hat{\gamma}_f$ | SE | $\hat{\gamma}_m$ | SE | $\hat{\beta}_o$ | SE | $\hat{\beta}_f$ | SE | $\hat{\beta}_m$ | SE | $F$ | Strict |
| rs114148385 | 1 | 42622942 | A/G | -0.015987 | 0.003490 | 0.017689 | 0.007105 | 0.015555 | 0.006595 | -0.006441 | 0.017516 | -0.008409 | 0.035873 | 0.014772 | 0.033371 | 20.984 | No |
| rs115430819 | 1 | 66568162 | A/G | -0.025292 | 0.005424 | 0.028576 | 0.010939 | 0.025259 | 0.010110 | -0.014299 | 0.027293 | -0.020012 | 0.055376 | 0.061936 | 0.051330 | 21.743 | No |
| rs2410886 | 3 | 194662301 | T/C | -0.015789 | 0.003104 | 0.015078 | 0.006345 | 0.015272 | 0.005846 | -0.025643 | 0.015457 | 0.025318 | 0.031366 | 0.024753 | 0.028847 | 25.874 | No |
| rs4140810 | 5 | 161484328 | C/T | -0.021249 | 0.004560 | 0.009333 | 0.009150 | 0.028519 | 0.008635 | 0.011471 | 0.022816 | -0.059880 | 0.045844 | 0.048042 | 0.043330 | 21.714 | No |
| rs16885329 | 7 | 81602019 | C/T | -0.014722 | 0.003206 | 0.021971 | 0.006478 | 0.006841 | 0.005996 | 0.028008 | 0.016020 | -0.006714 | 0.032411 | -0.033262 | 0.030229 | 21.087 | No |
| rs7898416 | 10 | 83700161 | G/A | -0.018167 | 0.003622 | 0.027434 | 0.007258 | 0.008419 | 0.006763 | -0.005601 | 0.018209 | 0.029669 | 0.036225 | -0.013645 | 0.033848 | 25.158 | No |
| rs191292222 | 12 | 63891878 | T/A | -0.022526 | 0.004813 | 0.016832 | 0.009392 | 0.025495 | 0.008517 | 0.020353 | 0.023732 | -0.006656 | 0.046952 | -0.018720 | 0.042765 | 21.905 | No |
| rs7996764 | 13 | 44977216 | C/T | 0.020456 | 0.004078 | -0.017272 | 0.008272 | -0.021219 | 0.007698 | -0.021807 | 0.020550 | -0.005838 | 0.041858 | 0.039240 | 0.039195 | 25.162 | No |
| rs190319 | 16 | 57935085 | C/T | 0.012842 | 0.002780 | -0.012093 | 0.005533 | -0.012826 | 0.005162 | 0.024687 | 0.013899 | -0.036767 | 0.027839 | -0.014285 | 0.025903 | 21.339 | No |
| rs2232864 | 22 | 24895952 | T/C | -0.037704 | 0.008113 | 0.047794 | 0.015810 | 0.024215 | 0.014277 | 0.046554 | 0.040193 | -0.042894 | 0.079338 | -0.048795 | 0.072768 | 21.598 | No |

**Table S257:** Eczema $\rightarrow$ Hay fever (10 SNPs, 0 at the stricter selection threshold)

| | | | | Exposure | | | | | | Outcome | | | | | | | |
|---|---|---|---|---|---|---|---|---|---|---|---|---|---|---|---|---|---|
| SNP | Chr | Position (bp) | EA/OA | $\hat{\gamma}_o$ | SE | $\hat{\gamma}_f$ | SE | $\hat{\gamma}_m$ | SE | $\hat{\beta}_o$ | SE | $\hat{\beta}_f$ | SE | $\hat{\beta}_m$ | SE | $F$ | Strict |
| rs114148385 | 1 | 42622942 | A/G | -0.015987 | 0.003490 | 0.017689 | 0.007105 | 0.015555 | 0.006595 | 0.011660 | 0.007669 | -0.005557 | 0.016091 | -0.015653 | 0.014935 | 20.984 | No |
| rs115430819 | 1 | 66568162 | A/G | -0.025292 | 0.005424 | 0.028576 | 0.010939 | 0.025259 | 0.010110 | 0.002737 | 0.011872 | -0.044711 | 0.024809 | 0.043068 | 0.022869 | 21.743 | No |
| rs2410886 | 3 | 194662301 | T/C | -0.015789 | 0.003104 | 0.015078 | 0.006345 | 0.015272 | 0.005846 | -0.001320 | 0.006745 | 0.017138 | 0.014113 | -0.013761 | 0.013062 | 25.874 | No |
| rs4140810 | 5 | 161484328 | C/T | -0.021249 | 0.004560 | 0.009333 | 0.009150 | 0.028519 | 0.008635 | -0.008782 | 0.009922 | 0.006304 | 0.020424 | 0.009955 | 0.019246 | 21.714 | No |
| rs16885329 | 7 | 81602019 | C/T | -0.014722 | 0.003206 | 0.021971 | 0.006478 | 0.006841 | 0.005996 | -0.003435 | 0.006970 | 0.019240 | 0.014374 | -0.012793 | 0.013403 | 21.087 | No |
| rs7898416 | 10 | 83700161 | G/A | -0.018167 | 0.003622 | 0.027434 | 0.007258 | 0.008419 | 0.006763 | -0.006407 | 0.007913 | 0.036786 | 0.016093 | -0.028695 | 0.014923 | 25.158 | No |
| rs191292222 | 12 | 63891878 | T/A | -0.022526 | 0.004813 | 0.016832 | 0.009392 | 0.025495 | 0.008517 | -0.004416 | 0.010489 | -0.012452 | 0.020913 | 0.028200 | 0.019026 | 21.905 | No |
| rs7996764 | 13 | 44977216 | C/T | 0.020456 | 0.004078 | -0.017272 | 0.008272 | -0.021219 | 0.007698 | -0.002246 | 0.008924 | 0.052372 | 0.018398 | -0.050818 | 0.017293 | 25.162 | No |
| rs190319 | 16 | 57935085 | C/T | 0.012842 | 0.002780 | -0.012093 | 0.005533 | -0.012826 | 0.005162 | 0.003340 | 0.006065 | -0.001239 | 0.012414 | -0.006881 | 0.011617 | 21.339 | No |
| rs2232864 | 22 | 24895952 | T/C | -0.037704 | 0.008113 | 0.047794 | 0.015810 | 0.024215 | 0.014277 | 0.030549 | 0.017581 | -0.040198 | 0.034439 | -0.030962 | 0.031219 | 21.598 | No |

**Table S258:** Eczema → HDL cholesterol (10 SNPs, 0 at the stricter selection threshold)

| | | | | Exposure | | | | | | Outcome | | | | | | | |
|---|---|---|---|---|---|---|---|---|---|---|---|---|---|---|---|---|---|
| SNP | Chr | Position (bp) | EA/OA | $\hat{\gamma}_o$ | SE | $\hat{\gamma}_f$ | SE | $\hat{\gamma}_m$ | SE | $\hat{\beta}_o$ | SE | $\hat{\beta}_f$ | SE | $\hat{\beta}_m$ | SE | $F$ | Strict |
| rs114148385 | 1 | 42622942 | A/G | -0.015987 | 0.003490 | 0.017689 | 0.007105 | 0.015555 | 0.006595 | 0.000071 | 0.019880 | -0.007668 | 0.040841 | -0.005017 | 0.037805 | 20.984 | No |
| rs115430819 | 1 | 66568162 | A/G | -0.025292 | 0.005424 | 0.028576 | 0.010939 | 0.025259 | 0.010110 | -0.011556 | 0.030696 | -0.065008 | 0.062715 | 0.118452 | 0.057699 | 21.743 | No |
| rs2410886 | 3 | 194662301 | T/C | -0.015789 | 0.003104 | 0.015078 | 0.006345 | 0.015272 | 0.005846 | 0.002233 | 0.017422 | 0.024849 | 0.035492 | -0.012994 | 0.032870 | 25.874 | No |
| rs4140810 | 5 | 161484328 | C/T | -0.021249 | 0.004560 | 0.009333 | 0.009150 | 0.028519 | 0.008635 | -0.000345 | 0.025651 | 0.034941 | 0.052393 | -0.039046 | 0.049445 | 21.714 | No |
| rs16885329 | 7 | 81602019 | C/T | -0.014722 | 0.003206 | 0.021971 | 0.006478 | 0.006841 | 0.005996 | 0.018054 | 0.018125 | -0.030296 | 0.036904 | 0.007635 | 0.034366 | 21.087 | No |
| rs7898416 | 10 | 83700161 | G/A | -0.018167 | 0.003622 | 0.027434 | 0.007258 | 0.008419 | 0.006763 | -0.023337 | 0.020440 | 0.051543 | 0.041107 | 0.014511 | 0.038652 | 25.158 | No |
| rs191292222 | 12 | 63891878 | T/A | -0.022526 | 0.004813 | 0.016832 | 0.009392 | 0.025495 | 0.008517 | 0.010961 | 0.027220 | 0.035077 | 0.053407 | -0.068284 | 0.048893 | 21.905 | No |
| rs7996764 | 13 | 44977216 | C/T | 0.020456 | 0.004078 | -0.017272 | 0.008272 | -0.021219 | 0.007698 | -0.016505 | 0.023201 | -0.009600 | 0.047469 | 0.036513 | 0.044116 | 25.162 | No |
| rs190319 | 16 | 57935085 | C/T | 0.012842 | 0.002780 | -0.012093 | 0.005533 | -0.012826 | 0.005162 | 0.000384 | 0.015784 | 0.011425 | 0.032163 | -0.020875 | 0.029864 | 21.339 | No |
| rs2232864 | 22 | 24895952 | T/C | -0.037704 | 0.008113 | 0.047794 | 0.015810 | 0.024215 | 0.014277 | -0.021519 | 0.046484 | 0.172351 | 0.090440 | -0.097316 | 0.082540 | 21.598 | No |

**Table S259:** Eczema → Height (10 SNPs, 0 at the stricter selection threshold)

| | | | | Exposure | | | | | | Outcome | | | | | | | |
|---|---|---|---|---|---|---|---|---|---|---|---|---|---|---|---|---|---|
| SNP | Chr | Position (bp) | EA/OA | $\hat{\gamma}_o$ | SE | $\hat{\gamma}_f$ | SE | $\hat{\gamma}_m$ | SE | $\hat{\beta}_o$ | SE | $\hat{\beta}_f$ | SE | $\hat{\beta}_m$ | SE | $F$ | Strict |
| rs114148385 | 1 | 42622942 | A/G | -0.015987 | 0.003490 | 0.017689 | 0.007105 | 0.015555 | 0.006595 | 0.019203 | 0.015738 | -0.067565 | 0.031689 | 0.055968 | 0.029637 | 20.984 | No |
| rs115430819 | 1 | 66568162 | A/G | -0.025292 | 0.005424 | 0.028576 | 0.010939 | 0.025259 | 0.010110 | 0.012985 | 0.024517 | 0.063044 | 0.048880 | -0.064236 | 0.045536 | 21.743 | No |
| rs2410886 | 3 | 194662301 | T/C | -0.015789 | 0.003104 | 0.015078 | 0.006345 | 0.015272 | 0.005846 | -0.005086 | 0.013733 | 0.003543 | 0.027511 | 0.029091 | 0.025589 | 25.874 | No |
| rs4140810 | 5 | 161484328 | C/T | -0.021249 | 0.004560 | 0.009333 | 0.009150 | 0.028519 | 0.008635 | -0.014648 | 0.020343 | 0.006094 | 0.040393 | 0.000497 | 0.038020 | 21.714 | No |
| rs16885329 | 7 | 81602019 | C/T | -0.014722 | 0.003206 | 0.021971 | 0.006478 | 0.006841 | 0.005996 | -0.000482 | 0.014257 | -0.036554 | 0.028520 | 0.048445 | 0.026650 | 21.087 | No |
| rs7898416 | 10 | 83700161 | G/A | -0.018167 | 0.003622 | 0.027434 | 0.007258 | 0.008419 | 0.006763 | 0.011140 | 0.016227 | -0.039318 | 0.031624 | 0.020507 | 0.029893 | 25.158 | No |
| rs191292222 | 12 | 63891878 | T/A | -0.022526 | 0.004813 | 0.016832 | 0.009392 | 0.025495 | 0.008517 | 0.001888 | 0.021455 | 0.014957 | 0.041465 | -0.026853 | 0.037980 | 21.905 | No |
| rs7996764 | 13 | 44977216 | C/T | 0.020456 | 0.004078 | -0.017272 | 0.008272 | -0.021219 | 0.007698 | 0.020076 | 0.018421 | -0.039276 | 0.036632 | 0.028755 | 0.034479 | 25.162 | No |
| rs190319 | 16 | 57935085 | C/T | 0.012842 | 0.002780 | -0.012093 | 0.005533 | -0.012826 | 0.005162 | 0.018093 | 0.012488 | -0.028368 | 0.024688 | -0.008916 | 0.023013 | 21.339 | No |
| rs2232864 | 22 | 24895952 | T/C | -0.037704 | 0.008113 | 0.047794 | 0.015810 | 0.024215 | 0.014277 | -0.006459 | 0.035895 | -0.000702 | 0.069641 | 0.060876 | 0.063201 | 21.598 | No |

**Table S260:** Eczema $\rightarrow$ Hourly income (10 SNPs, 0 at the stricter selection threshold)

| | | | | Exposure | | | | | | Outcome | | | | | | | |
|---|---|---|---|---|---|---|---|---|---|---|---|---|---|---|---|---|---|
| SNP | Chr | Position (bp) | EA/OA | $\hat{\gamma}_o$ | SE | $\hat{\gamma}_f$ | SE | $\hat{\gamma}_m$ | SE | $\hat{\beta}_o$ | SE | $\hat{\beta}_f$ | SE | $\hat{\beta}_m$ | SE | $F$ | Strict |
| rs114148385 | 1 | 42622942 | A/G | -0.015987 | 0.003490 | 0.017689 | 0.007105 | 0.015555 | 0.006595 | -0.038372 | 0.022992 | 0.052145 | 0.043096 | 0.000107 | 0.039523 | 20.984 | No |
| rs115430819 | 1 | 66568162 | A/G | -0.025292 | 0.005424 | 0.028576 | 0.010939 | 0.025259 | 0.010110 | 0.057035 | 0.035616 | -0.096611 | 0.065670 | 0.009721 | 0.059725 | 21.743 | No |
| rs2410886 | 3 | 194662301 | T/C | -0.015789 | 0.003104 | 0.015078 | 0.006345 | 0.015272 | 0.005846 | 0.013400 | 0.020130 | -0.056684 | 0.037753 | 0.040962 | 0.034398 | 25.874 | No |
| rs4140810 | 5 | 161484328 | C/T | -0.021249 | 0.004560 | 0.009333 | 0.009150 | 0.028519 | 0.008635 | -0.008607 | 0.029483 | 0.024918 | 0.054668 | 0.012082 | 0.051062 | 21.714 | No |
| rs16885329 | 7 | 81602019 | C/T | -0.014722 | 0.003206 | 0.021971 | 0.006478 | 0.006841 | 0.005996 | 0.002036 | 0.020711 | 0.011777 | 0.038468 | -0.014761 | 0.035424 | 21.087 | No |
| rs7898416 | 10 | 83700161 | G/A | -0.018167 | 0.003622 | 0.027434 | 0.007258 | 0.008419 | 0.006763 | -0.000931 | 0.023718 | 0.013746 | 0.043240 | -0.007761 | 0.040029 | 25.158 | No |
| rs191292222 | 12 | 63891878 | T/A | -0.022526 | 0.004813 | 0.016832 | 0.009392 | 0.025495 | 0.008517 | 0.033469 | 0.031094 | -0.030656 | 0.056059 | -0.034375 | 0.050349 | 21.905 | No |
| rs7996764 | 13 | 44977216 | C/T | 0.020456 | 0.004078 | -0.017272 | 0.008272 | -0.021219 | 0.007698 | 0.032113 | 0.026428 | -0.020031 | 0.049501 | -0.047674 | 0.045484 | 25.162 | No |
| rs190319 | 16 | 57935085 | C/T | 0.012842 | 0.002780 | -0.012093 | 0.005533 | -0.012826 | 0.005162 | -0.001963 | 0.017910 | -0.016540 | 0.033401 | 0.026699 | 0.030587 | 21.339 | No |
| rs2232864 | 22 | 24895952 | T/C | -0.037704 | 0.008113 | 0.047794 | 0.015810 | 0.024215 | 0.014277 | 0.081509 | 0.052581 | 0.076156 | 0.095099 | -0.163631 | 0.083951 | 21.598 | No |

**Table S261:** Eczema $\rightarrow$ Household income (10 SNPs, 0 at the stricter selection threshold)

| | | | | Exposure | | | | | | Outcome | | | | | | | |
|---|---|---|---|---|---|---|---|---|---|---|---|---|---|---|---|---|---|
| SNP | Chr | Position (bp) | EA/OA | $\hat{\gamma}_o$ | SE | $\hat{\gamma}_f$ | SE | $\hat{\gamma}_m$ | SE | $\hat{\beta}_o$ | SE | $\hat{\beta}_f$ | SE | $\hat{\beta}_m$ | SE | $F$ | Strict |
| rs114148385 | 1 | 42622942 | A/G | -0.015987 | 0.003490 | 0.017689 | 0.007105 | 0.015555 | 0.006595 | 0.025431 | 0.018613 | -0.048601 | 0.037516 | -0.016538 | 0.034870 | 20.984 | No |
| rs115430819 | 1 | 66568162 | A/G | -0.025292 | 0.005424 | 0.028576 | 0.010939 | 0.025259 | 0.010110 | 0.062809 | 0.028897 | -0.104748 | 0.057093 | -0.000448 | 0.052761 | 21.743 | No |
| rs2410886 | 3 | 194662301 | T/C | -0.015789 | 0.003104 | 0.015078 | 0.006345 | 0.015272 | 0.005846 | 0.002972 | 0.016340 | 0.050316 | 0.032628 | -0.046490 | 0.030086 | 25.874 | No |
| rs4140810 | 5 | 161484328 | C/T | -0.021249 | 0.004560 | 0.009333 | 0.009150 | 0.028519 | 0.008635 | 0.001531 | 0.023871 | -0.037820 | 0.047422 | 0.067013 | 0.044771 | 21.714 | No |
| rs16885329 | 7 | 81602019 | C/T | -0.014722 | 0.003206 | 0.021971 | 0.006478 | 0.006841 | 0.005996 | 0.014126 | 0.016848 | -0.019104 | 0.033867 | -0.018687 | 0.031593 | 21.087 | No |
| rs7898416 | 10 | 83700161 | G/A | -0.018167 | 0.003622 | 0.027434 | 0.007258 | 0.008419 | 0.006763 | 0.011720 | 0.019222 | -0.003611 | 0.037322 | -0.030878 | 0.034953 | 25.158 | No |
| rs191292222 | 12 | 63891878 | T/A | -0.022526 | 0.004813 | 0.016832 | 0.009392 | 0.025495 | 0.008517 | 0.009099 | 0.025262 | -0.015897 | 0.048870 | -0.008886 | 0.044347 | 21.905 | No |
| rs7996764 | 13 | 44977216 | C/T | 0.020456 | 0.004078 | -0.017272 | 0.008272 | -0.021219 | 0.007698 | 0.023098 | 0.021760 | -0.011252 | 0.043644 | -0.020599 | 0.040758 | 25.162 | No |
| rs190319 | 16 | 57935085 | C/T | 0.012842 | 0.002780 | -0.012093 | 0.005533 | -0.012826 | 0.005162 | -0.015969 | 0.014725 | 0.034304 | 0.029108 | 0.004599 | 0.026949 | 21.339 | No |
| rs2232864 | 22 | 24895952 | T/C | -0.037704 | 0.008113 | 0.047794 | 0.015810 | 0.024215 | 0.014277 | 0.061420 | 0.042810 | -0.057468 | 0.083060 | -0.004172 | 0.076456 | 21.598 | No |

**Table S262:** Eczema → Migraine (10 SNPs, 0 at the stricter selection threshold)

| | | | | Exposure | | | | | | Outcome | | | | | | | |
|---|---|---|---|---|---|---|---|---|---|---|---|---|---|---|---|---|---|
| SNP | Chr | Position (bp) | EA/OA | $\hat{\gamma}_o$ | SE | $\hat{\gamma}_f$ | SE | $\hat{\gamma}_m$ | SE | $\hat{\beta}_o$ | SE | $\hat{\beta}_f$ | SE | $\hat{\beta}_m$ | SE | $F$ | Strict |
| rs114148385 | 1 | 42622942 | A/G | -0.015987 | 0.003490 | 0.017689 | 0.007105 | 0.015555 | 0.006595 | -0.013399 | 0.006064 | 0.015659 | 0.012394 | 0.006739 | 0.011502 | 20.984 | No |
| rs115430819 | 1 | 66568162 | A/G | -0.025292 | 0.005424 | 0.028576 | 0.010939 | 0.025259 | 0.010110 | -0.019999 | 0.009422 | 0.020784 | 0.018930 | 0.011712 | 0.017517 | 21.743 | No |
| rs2410886 | 3 | 194662301 | T/C | -0.015789 | 0.003104 | 0.015078 | 0.006345 | 0.015272 | 0.005846 | 0.002457 | 0.005345 | -0.012936 | 0.010861 | 0.006834 | 0.010032 | 25.874 | No |
| rs4140810 | 5 | 161484328 | C/T | -0.021249 | 0.004560 | 0.009333 | 0.009150 | 0.028519 | 0.008635 | -0.005763 | 0.007857 | -0.014646 | 0.015884 | 0.027440 | 0.014945 | 21.714 | No |
| rs16885329 | 7 | 81602019 | C/T | -0.014722 | 0.003206 | 0.021971 | 0.006478 | 0.006841 | 0.005996 | 0.010731 | 0.005545 | -0.008581 | 0.011225 | -0.009291 | 0.010434 | 21.087 | No |
| rs7898416 | 10 | 83700161 | G/A | -0.018167 | 0.003622 | 0.027434 | 0.007258 | 0.008419 | 0.006763 | -0.004388 | 0.006270 | 0.007031 | 0.012445 | -0.000780 | 0.011648 | 25.158 | No |
| rs191292222 | 12 | 63891878 | T/A | -0.022526 | 0.004813 | 0.016832 | 0.009392 | 0.025495 | 0.008517 | 0.010445 | 0.008305 | -0.026165 | 0.016151 | 0.012072 | 0.014712 | 21.905 | No |
| rs7996764 | 13 | 44977216 | C/T | 0.020456 | 0.004078 | -0.017272 | 0.008272 | -0.021219 | 0.007698 | -0.004547 | 0.007076 | 0.019613 | 0.014374 | -0.008512 | 0.013423 | 25.162 | No |
| rs190319 | 16 | 57935085 | C/T | 0.012842 | 0.002780 | -0.012093 | 0.005533 | -0.012826 | 0.005162 | -0.001301 | 0.004791 | 0.013688 | 0.009635 | -0.008448 | 0.008941 | 21.339 | No |
| rs2232864 | 22 | 24895952 | T/C | -0.037704 | 0.008113 | 0.047794 | 0.015810 | 0.024215 | 0.014277 | 0.005311 | 0.013838 | -0.008847 | 0.027515 | -0.010508 | 0.024869 | 21.598 | No |

**Table S263:** Eczema → Morningness (10 SNPs, 0 at the stricter selection threshold)

| | | | | Exposure | | | | | | Outcome | | | | | | | |
|---|---|---|---|---|---|---|---|---|---|---|---|---|---|---|---|---|---|
| SNP | Chr | Position (bp) | EA/OA | $\hat{\gamma}_o$ | SE | $\hat{\gamma}_f$ | SE | $\hat{\gamma}_m$ | SE | $\hat{\beta}_o$ | SE | $\hat{\beta}_f$ | SE | $\hat{\beta}_m$ | SE | $F$ | Strict |
| rs114148385 | 1 | 42622942 | A/G | -0.015987 | 0.003490 | 0.017689 | 0.007105 | 0.015555 | 0.006595 | 0.016058 | 0.019036 | -0.019714 | 0.038990 | -0.001977 | 0.036213 | 20.984 | No |
| rs115430819 | 1 | 66568162 | A/G | -0.025292 | 0.005424 | 0.028576 | 0.010939 | 0.025259 | 0.010110 | 0.027315 | 0.029513 | 0.016954 | 0.059715 | -0.081739 | 0.055272 | 21.743 | No |
| rs2410886 | 3 | 194662301 | T/C | -0.015789 | 0.003104 | 0.015078 | 0.006345 | 0.015272 | 0.005846 | 0.038753 | 0.016791 | -0.023196 | 0.034112 | -0.045075 | 0.031455 | 25.874 | No |
| rs4140810 | 5 | 161484328 | C/T | -0.021249 | 0.004560 | 0.009333 | 0.009150 | 0.028519 | 0.008635 | -0.007286 | 0.024660 | 0.039602 | 0.049867 | -0.019613 | 0.046911 | 21.714 | No |
| rs16885329 | 7 | 81602019 | C/T | -0.014722 | 0.003206 | 0.021971 | 0.006478 | 0.006841 | 0.005996 | 0.013011 | 0.017406 | -0.058456 | 0.035242 | 0.039285 | 0.032740 | 21.087 | No |
| rs7898416 | 10 | 83700161 | G/A | -0.018167 | 0.003622 | 0.027434 | 0.007258 | 0.008419 | 0.006763 | -0.011051 | 0.019713 | 0.038929 | 0.039245 | -0.009530 | 0.036658 | 25.158 | No |
| rs191292222 | 12 | 63891878 | T/A | -0.022526 | 0.004813 | 0.016832 | 0.009392 | 0.025495 | 0.008517 | -0.007585 | 0.025977 | -0.018825 | 0.051031 | 0.019626 | 0.046333 | 21.905 | No |
| rs7996764 | 13 | 44977216 | C/T | 0.020456 | 0.004078 | -0.017272 | 0.008272 | -0.021219 | 0.007698 | -0.002873 | 0.022254 | 0.054858 | 0.045337 | -0.068090 | 0.042464 | 25.162 | No |
| rs190319 | 16 | 57935085 | C/T | 0.012842 | 0.002780 | -0.012093 | 0.005533 | -0.012826 | 0.005162 | -0.020158 | 0.015073 | -0.004642 | 0.030304 | 0.033176 | 0.028165 | 21.339 | No |
| rs2232864 | 22 | 24895952 | T/C | -0.037704 | 0.008113 | 0.047794 | 0.015810 | 0.024215 | 0.014277 | -0.041792 | 0.043623 | 0.088078 | 0.085618 | 0.039318 | 0.078077 | 21.598 | No |

**Table S264:** Eczema $\rightarrow$ Myopia (10 SNPs, 0 at the stricter selection threshold)

| | | | | Exposure | | | | | | Outcome | | | | | | | |
|---|---|---|---|---|---|---|---|---|---|---|---|---|---|---|---|---|---|
| SNP | Chr | Position (bp) | EA/OA | $\hat{\gamma}_o$ | SE | $\hat{\gamma}_f$ | SE | $\hat{\gamma}_m$ | SE | $\hat{\beta}_o$ | SE | $\hat{\beta}_f$ | SE | $\hat{\beta}_m$ | SE | $F$ | Strict |
| rs114148385 | 1 | 42622942 | A/G | -0.015987 | 0.003490 | 0.017689 | 0.007105 | 0.015555 | 0.006595 | -0.015433 | 0.014226 | -0.016888 | 0.025764 | 0.048477 | 0.023661 | 20.984 | No |
| rs115430819 | 1 | 66568162 | A/G | -0.025292 | 0.005424 | 0.028576 | 0.010939 | 0.025259 | 0.010110 | -0.001912 | 0.022143 | 0.046132 | 0.038577 | -0.039046 | 0.034900 | 21.743 | No |
| rs2410886 | 3 | 194662301 | T/C | -0.015789 | 0.003104 | 0.015078 | 0.006345 | 0.015272 | 0.005846 | 0.000581 | 0.012267 | -0.021919 | 0.022060 | 0.020995 | 0.020158 | 25.874 | No |
| rs4140810 | 5 | 161484328 | C/T | -0.021249 | 0.004560 | 0.009333 | 0.009150 | 0.028519 | 0.008635 | -0.022812 | 0.018301 | 0.010582 | 0.032488 | 0.042670 | 0.030629 | 21.714 | No |
| rs16885329 | 7 | 81602019 | C/T | -0.014722 | 0.003206 | 0.021971 | 0.006478 | 0.006841 | 0.005996 | 0.000164 | 0.012871 | -0.015724 | 0.022901 | 0.013410 | 0.021163 | 21.087 | No |
| rs7898416 | 10 | 83700161 | G/A | -0.018167 | 0.003622 | 0.027434 | 0.007258 | 0.008419 | 0.006763 | -0.001489 | 0.014801 | 0.001849 | 0.026176 | 0.000078 | 0.024563 | 25.158 | No |
| rs191292222 | 12 | 63891878 | T/A | -0.022526 | 0.004813 | 0.016832 | 0.009392 | 0.025495 | 0.008517 | 0.009941 | 0.019204 | -0.047433 | 0.033201 | 0.026894 | 0.029873 | 21.905 | No |
| rs7996764 | 13 | 44977216 | C/T | 0.020456 | 0.004078 | -0.017272 | 0.008272 | -0.021219 | 0.007698 | 0.008066 | 0.016677 | 0.000908 | 0.029438 | -0.001503 | 0.027227 | 25.162 | No |
| rs190319 | 16 | 57935085 | C/T | 0.012842 | 0.002780 | -0.012093 | 0.005533 | -0.012826 | 0.005162 | -0.002557 | 0.011107 | -0.016619 | 0.020058 | 0.026200 | 0.018081 | 21.339 | No |
| rs2232864 | 22 | 24895952 | T/C | -0.037704 | 0.008113 | 0.047794 | 0.015810 | 0.024215 | 0.014277 | -0.048781 | 0.032477 | 0.064593 | 0.057249 | 0.029416 | 0.050307 | 21.598 | No |

**Table S265:** Eczema $\rightarrow$ Neuroticism (10 SNPs, 0 at the stricter selection threshold)

| | | | | Exposure | | | | | | Outcome | | | | | | | |
|---|---|---|---|---|---|---|---|---|---|---|---|---|---|---|---|---|---|
| SNP | Chr | Position (bp) | EA/OA | $\hat{\gamma}_o$ | SE | $\hat{\gamma}_f$ | SE | $\hat{\gamma}_m$ | SE | $\hat{\beta}_o$ | SE | $\hat{\beta}_f$ | SE | $\hat{\beta}_m$ | SE | $F$ | Strict |
| rs114148385 | 1 | 42622942 | A/G | -0.015987 | 0.003490 | 0.017689 | 0.007105 | 0.015555 | 0.006595 | -0.034034 | 0.021229 | 0.079712 | 0.042650 | -0.019231 | 0.039599 | 20.984 | No |
| rs115430819 | 1 | 66568162 | A/G | -0.025292 | 0.005424 | 0.028576 | 0.010939 | 0.025259 | 0.010110 | -0.045111 | 0.032873 | 0.110233 | 0.065030 | -0.029181 | 0.059592 | 21.743 | No |
| rs2410886 | 3 | 194662301 | T/C | -0.015789 | 0.003104 | 0.015078 | 0.006345 | 0.015272 | 0.005846 | -0.003991 | 0.018474 | 0.007758 | 0.036879 | 0.002664 | 0.033890 | 25.874 | No |
| rs4140810 | 5 | 161484328 | C/T | -0.021249 | 0.004560 | 0.009333 | 0.009150 | 0.028519 | 0.008635 | -0.001264 | 0.027186 | -0.011523 | 0.054378 | 0.025819 | 0.051140 | 21.714 | No |
| rs16885329 | 7 | 81602019 | C/T | -0.014722 | 0.003206 | 0.021971 | 0.006478 | 0.006841 | 0.005996 | 0.026556 | 0.019161 | -0.050794 | 0.038351 | -0.010162 | 0.035613 | 21.087 | No |
| rs7898416 | 10 | 83700161 | G/A | -0.018167 | 0.003622 | 0.027434 | 0.007258 | 0.008419 | 0.006763 | 0.011240 | 0.021746 | -0.031172 | 0.042592 | 0.001866 | 0.039706 | 25.158 | No |
| rs191292222 | 12 | 63891878 | T/A | -0.022526 | 0.004813 | 0.016832 | 0.009392 | 0.025495 | 0.008517 | 0.000311 | 0.028440 | -0.008384 | 0.054855 | 0.012389 | 0.049530 | 21.905 | No |
| rs7996764 | 13 | 44977216 | C/T | 0.020456 | 0.004078 | -0.017272 | 0.008272 | -0.021219 | 0.007698 | -0.018112 | 0.024430 | 0.032513 | 0.049524 | -0.007029 | 0.046391 | 25.162 | No |
| rs190319 | 16 | 57935085 | C/T | 0.012842 | 0.002780 | -0.012093 | 0.005533 | -0.012826 | 0.005162 | -0.017062 | 0.016611 | 0.022217 | 0.033016 | 0.004446 | 0.030675 | 21.339 | No |
| rs2232864 | 22 | 24895952 | T/C | -0.037704 | 0.008113 | 0.047794 | 0.015810 | 0.024215 | 0.014277 | -0.119659 | 0.048901 | 0.164781 | 0.094618 | 0.075811 | 0.086517 | 21.598 | No |

**Table S266:** Eczema $\rightarrow$ Non-HDL cholesterol (10 SNPs, 0 at the stricter selection threshold)

| | | | | Exposure | | | | | | Outcome | | | | | | | |
|---|---|---|---|---|---|---|---|---|---|---|---|---|---|---|---|---|---|
| SNP | Chr | Position (bp) | EA/OA | $\hat{\gamma}_o$ | SE | $\hat{\gamma}_f$ | SE | $\hat{\gamma}_m$ | SE | $\hat{\beta}_o$ | SE | $\hat{\beta}_f$ | SE | $\hat{\beta}_m$ | SE | $F$ | Strict |
| rs114148385 | 1 | 42622942 | A/G | -0.015987 | 0.003490 | 0.017689 | 0.007105 | 0.015555 | 0.006595 | 0.016052 | 0.019257 | 0.034949 | 0.039453 | -0.067204 | 0.036646 | 20.984 | No |
| rs115430819 | 1 | 66568162 | A/G | -0.025292 | 0.005424 | 0.028576 | 0.010939 | 0.025259 | 0.010110 | 0.055425 | 0.029923 | -0.085995 | 0.060799 | -0.021802 | 0.056036 | 21.743 | No |
| rs2410886 | 3 | 194662301 | T/C | -0.015789 | 0.003104 | 0.015078 | 0.006345 | 0.015272 | 0.005846 | -0.000013 | 0.016931 | 0.020475 | 0.034603 | -0.019332 | 0.031967 | 25.874 | No |
| rs4140810 | 5 | 161484328 | C/T | -0.021249 | 0.004560 | 0.009333 | 0.009150 | 0.028519 | 0.008635 | -0.000101 | 0.024989 | -0.079663 | 0.050933 | 0.082932 | 0.047828 | 21.714 | No |
| rs16885329 | 7 | 81602019 | C/T | -0.014722 | 0.003206 | 0.021971 | 0.006478 | 0.006841 | 0.005996 | -0.007852 | 0.017556 | 0.021340 | 0.035749 | -0.010133 | 0.033193 | 21.087 | No |
| rs7898416 | 10 | 83700161 | G/A | -0.018167 | 0.003622 | 0.027434 | 0.007258 | 0.008419 | 0.006763 | -0.013394 | 0.019822 | 0.076608 | 0.039977 | -0.052759 | 0.037567 | 25.158 | No |
| rs191292222 | 12 | 63891878 | T/A | -0.022526 | 0.004813 | 0.016832 | 0.009392 | 0.025495 | 0.008517 | -0.014984 | 0.026344 | 0.030003 | 0.051600 | -0.009363 | 0.047081 | 21.905 | No |
| rs7996764 | 13 | 44977216 | C/T | 0.020456 | 0.004078 | -0.017272 | 0.008272 | -0.021219 | 0.007698 | -0.022479 | 0.022481 | 0.117103 | 0.045889 | -0.077633 | 0.042864 | 25.162 | No |
| rs190319 | 16 | 57935085 | C/T | 0.012842 | 0.002780 | -0.012093 | 0.005533 | -0.012826 | 0.005162 | 0.003410 | 0.015273 | 0.021287 | 0.030966 | -0.025751 | 0.028756 | 21.339 | No |
| rs2232864 | 22 | 24895952 | T/C | -0.037704 | 0.008113 | 0.047794 | 0.015810 | 0.024215 | 0.014277 | -0.023455 | 0.044247 | 0.021058 | 0.087665 | -0.006764 | 0.079605 | 21.598 | No |

**Table S267:** Eczema $\rightarrow$ Number of children (10 SNPs, 0 at the stricter selection threshold)

| | | | | Exposure | | | | | | Outcome | | | | | | | |
|---|---|---|---|---|---|---|---|---|---|---|---|---|---|---|---|---|---|
| SNP | Chr | Position (bp) | EA/OA | $\hat{\gamma}_o$ | SE | $\hat{\gamma}_f$ | SE | $\hat{\gamma}_m$ | SE | $\hat{\beta}_o$ | SE | $\hat{\beta}_f$ | SE | $\hat{\beta}_m$ | SE | $F$ | Strict |
| rs114148385 | 1 | 42622942 | A/G | -0.015987 | 0.003490 | 0.017689 | 0.007105 | 0.015555 | 0.006595 | -0.037199 | 0.018848 | 0.043823 | 0.038744 | 0.019397 | 0.035948 | 20.984 | No |
| rs115430819 | 1 | 66568162 | A/G | -0.025292 | 0.005424 | 0.028576 | 0.010939 | 0.025259 | 0.010110 | -0.029449 | 0.029215 | 0.005385 | 0.059223 | 0.049606 | 0.054877 | 21.743 | No |
| rs2410886 | 3 | 194662301 | T/C | -0.015789 | 0.003104 | 0.015078 | 0.006345 | 0.015272 | 0.005846 | -0.011835 | 0.016613 | -0.020972 | 0.033821 | 0.041853 | 0.031189 | 25.874 | No |
| rs4140810 | 5 | 161484328 | C/T | -0.021249 | 0.004560 | 0.009333 | 0.009150 | 0.028519 | 0.008635 | -0.021570 | 0.024436 | -0.064590 | 0.049454 | 0.089087 | 0.046554 | 21.714 | No |
| rs16885329 | 7 | 81602019 | C/T | -0.014722 | 0.003206 | 0.021971 | 0.006478 | 0.006841 | 0.005996 | -0.003202 | 0.017231 | 0.030426 | 0.034944 | -0.029507 | 0.032464 | 21.087 | No |
| rs7898416 | 10 | 83700161 | G/A | -0.018167 | 0.003622 | 0.027434 | 0.007258 | 0.008419 | 0.006763 | 0.005493 | 0.019521 | -0.016246 | 0.038917 | 0.007487 | 0.036385 | 25.158 | No |
| rs191292222 | 12 | 63891878 | T/A | -0.022526 | 0.004813 | 0.016832 | 0.009392 | 0.025495 | 0.008517 | 0.008625 | 0.025732 | 0.036734 | 0.050675 | -0.037830 | 0.046038 | 21.905 | No |
| rs7996764 | 13 | 44977216 | C/T | 0.020456 | 0.004078 | -0.017272 | 0.008272 | -0.021219 | 0.007698 | 0.011196 | 0.022012 | 0.009985 | 0.044896 | -0.042287 | 0.042055 | 25.162 | No |
| rs190319 | 16 | 57935085 | C/T | 0.012842 | 0.002780 | -0.012093 | 0.005533 | -0.012826 | 0.005162 | 0.020444 | 0.014933 | -0.013682 | 0.030027 | -0.020176 | 0.027904 | 21.339 | No |
| rs2232864 | 22 | 24895952 | T/C | -0.037704 | 0.008113 | 0.047794 | 0.015810 | 0.024215 | 0.014277 | 0.037479 | 0.043155 | -0.014468 | 0.084939 | -0.049799 | 0.077470 | 21.598 | No |

**Table S268:** Eczema $\rightarrow$ Self-rated health (10 SNPs, 0 at the stricter selection threshold)

| | | | | Exposure | | | | | | Outcome | | | | | | | |
|---|---|---|---|---|---|---|---|---|---|---|---|---|---|---|---|---|---|
| SNP | Chr | Position (bp) | EA/OA | $\hat{\gamma}_o$ | SE | $\hat{\gamma}_f$ | SE | $\hat{\gamma}_m$ | SE | $\hat{\beta}_o$ | SE | $\hat{\beta}_f$ | SE | $\hat{\beta}_m$ | SE | $F$ | Strict |
| rs114148385 | 1 | 42622942 | A/G | -0.015987 | 0.003490 | 0.017689 | 0.007105 | 0.015555 | 0.006595 | 0.034383 | 0.018965 | -0.108535 | 0.038810 | 0.041049 | 0.036031 | 20.984 | No |
| rs115430819 | 1 | 66568162 | A/G | -0.025292 | 0.005424 | 0.028576 | 0.010939 | 0.025259 | 0.010110 | 0.022243 | 0.029353 | -0.031746 | 0.059402 | 0.007344 | 0.054992 | 21.743 | No |
| rs2410886 | 3 | 194662301 | T/C | -0.015789 | 0.003104 | 0.015078 | 0.006345 | 0.015272 | 0.005846 | 0.007507 | 0.016684 | -0.035618 | 0.033952 | 0.017027 | 0.031297 | 25.874 | No |
| rs4140810 | 5 | 161484328 | C/T | -0.021249 | 0.004560 | 0.009333 | 0.009150 | 0.028519 | 0.008635 | 0.016571 | 0.024512 | 0.058744 | 0.049544 | -0.080186 | 0.046573 | 21.714 | No |
| rs16885329 | 7 | 81602019 | C/T | -0.014722 | 0.003206 | 0.021971 | 0.006478 | 0.006841 | 0.005996 | -0.000699 | 0.017292 | 0.048934 | 0.035020 | -0.025820 | 0.032554 | 21.087 | No |
| rs7898416 | 10 | 83700161 | G/A | -0.018167 | 0.003622 | 0.027434 | 0.007258 | 0.008419 | 0.006763 | 0.018707 | 0.019612 | 0.012986 | 0.038966 | -0.053260 | 0.036429 | 25.158 | No |
| rs191292222 | 12 | 63891878 | T/A | -0.022526 | 0.004813 | 0.016832 | 0.009392 | 0.025495 | 0.008517 | -0.004608 | 0.025853 | 0.049777 | 0.050719 | -0.053581 | 0.046094 | 21.905 | No |
| rs7996764 | 13 | 44977216 | C/T | 0.020456 | 0.004078 | -0.017272 | 0.008272 | -0.021219 | 0.007698 | -0.020470 | 0.022160 | 0.002987 | 0.045062 | 0.041851 | 0.042203 | 25.162 | No |
| rs190319 | 16 | 57935085 | C/T | 0.012842 | 0.002780 | -0.012093 | 0.005533 | -0.012826 | 0.005162 | -0.000972 | 0.015001 | 0.027310 | 0.030153 | -0.014608 | 0.028021 | 21.339 | No |
| rs2232864 | 22 | 24895952 | T/C | -0.037704 | 0.008113 | 0.047794 | 0.015810 | 0.024215 | 0.014277 | 0.045625 | 0.043365 | -0.042286 | 0.085053 | -0.026072 | 0.077571 | 21.598 | No |

**Table S269:** Eczema $\rightarrow$ Subjective well-being (10 SNPs, 0 at the stricter selection threshold)

| | | | | Exposure | | | | | | Outcome | | | | | | | |
|---|---|---|---|---|---|---|---|---|---|---|---|---|---|---|---|---|---|
| SNP | Chr | Position (bp) | EA/OA | $\hat{\gamma}_o$ | SE | $\hat{\gamma}_f$ | SE | $\hat{\gamma}_m$ | SE | $\hat{\beta}_o$ | SE | $\hat{\beta}_f$ | SE | $\hat{\beta}_m$ | SE | $F$ | Strict |
| rs114148385 | 1 | 42622942 | A/G | -0.015987 | 0.003490 | 0.017689 | 0.007105 | 0.015555 | 0.006595 | 0.029921 | 0.030718 | -0.051835 | 0.062637 | -0.001029 | 0.058943 | 20.984 | No |
| rs115430819 | 1 | 66568162 | A/G | -0.025292 | 0.005424 | 0.028576 | 0.010939 | 0.025259 | 0.010110 | 0.007830 | 0.047035 | 0.056941 | 0.092329 | -0.052619 | 0.084618 | 21.743 | No |
| rs2410886 | 3 | 194662301 | T/C | -0.015789 | 0.003104 | 0.015078 | 0.006345 | 0.015272 | 0.005846 | 0.025283 | 0.026649 | -0.071756 | 0.053402 | 0.019063 | 0.049091 | 25.874 | No |
| rs4140810 | 5 | 161484328 | C/T | -0.021249 | 0.004560 | 0.009333 | 0.009150 | 0.028519 | 0.008635 | 0.001247 | 0.039902 | -0.015148 | 0.079491 | -0.009313 | 0.072987 | 21.714 | No |
| rs16885329 | 7 | 81602019 | C/T | -0.014722 | 0.003206 | 0.021971 | 0.006478 | 0.006841 | 0.005996 | -0.036833 | 0.027701 | 0.031499 | 0.055318 | 0.033536 | 0.052409 | 21.087 | No |
| rs7898416 | 10 | 83700161 | G/A | -0.018167 | 0.003622 | 0.027434 | 0.007258 | 0.008419 | 0.006763 | 0.023348 | 0.031565 | -0.010190 | 0.062328 | -0.022339 | 0.058658 | 25.158 | No |
| rs191292222 | 12 | 63891878 | T/A | -0.022526 | 0.004813 | 0.016832 | 0.009392 | 0.025495 | 0.008517 | 0.047730 | 0.041090 | -0.004003 | 0.080007 | -0.082612 | 0.076128 | 21.905 | No |
| rs7996764 | 13 | 44977216 | C/T | 0.020456 | 0.004078 | -0.017272 | 0.008272 | -0.021219 | 0.007698 | 0.041446 | 0.036312 | 0.037974 | 0.071665 | -0.102105 | 0.067210 | 25.162 | No |
| rs190319 | 16 | 57935085 | C/T | 0.012842 | 0.002780 | -0.012093 | 0.005533 | -0.012826 | 0.005162 | 0.007818 | 0.024060 | -0.056182 | 0.048816 | 0.042636 | 0.045321 | 21.339 | No |
| rs2232864 | 22 | 24895952 | T/C | -0.037704 | 0.008113 | 0.047794 | 0.015810 | 0.024215 | 0.014277 | 0.030818 | 0.072040 | -0.103061 | 0.136600 | 0.022264 | 0.125608 | 21.598 | No |

**Table S270:** Eczema $\rightarrow$ Systolic blood pressure (10 SNPs, 0 at the stricter selection threshold)

| | | | | Exposure | | | | | | Outcome | | | | | | | |
|---|---|---|---|---|---|---|---|---|---|---|---|---|---|---|---|---|---|
| SNP | Chr | Position (bp) | EA/OA | $\hat{\gamma}_o$ | SE | $\hat{\gamma}_f$ | SE | $\hat{\gamma}_m$ | SE | $\hat{\beta}_o$ | SE | $\hat{\beta}_f$ | SE | $\hat{\beta}_m$ | SE | $F$ | Strict |
| rs114148385 | 1 | 42622942 | A/G | -0.015987 | 0.003490 | 0.017689 | 0.007105 | 0.015555 | 0.006595 | -0.015336 | 0.018967 | -0.017270 | 0.038955 | 0.067891 | 0.036278 | 20.984 | No |
| rs115430819 | 1 | 66568162 | A/G | -0.025292 | 0.005424 | 0.028576 | 0.010939 | 0.025259 | 0.010110 | 0.049452 | 0.029407 | -0.061864 | 0.059747 | -0.038982 | 0.055288 | 21.743 | No |
| rs2410886 | 3 | 194662301 | T/C | -0.015789 | 0.003104 | 0.015078 | 0.006345 | 0.015272 | 0.005846 | -0.020005 | 0.016640 | -0.001732 | 0.034079 | 0.035983 | 0.031490 | 25.874 | No |
| rs4140810 | 5 | 161484328 | C/T | -0.021249 | 0.004560 | 0.009333 | 0.009150 | 0.028519 | 0.008635 | 0.007111 | 0.024594 | -0.063210 | 0.049962 | 0.037827 | 0.047020 | 21.714 | No |
| rs16885329 | 7 | 81602019 | C/T | -0.014722 | 0.003206 | 0.021971 | 0.006478 | 0.006841 | 0.005996 | -0.025089 | 0.017285 | 0.062814 | 0.035184 | -0.019007 | 0.032744 | 21.087 | No |
| rs7898416 | 10 | 83700161 | G/A | -0.018167 | 0.003622 | 0.027434 | 0.007258 | 0.008419 | 0.006763 | -0.006774 | 0.019554 | -0.012145 | 0.039141 | 0.017833 | 0.036654 | 25.158 | No |
| rs191292222 | 12 | 63891878 | T/A | -0.022526 | 0.004813 | 0.016832 | 0.009392 | 0.025495 | 0.008517 | 0.005805 | 0.025880 | 0.000576 | 0.050980 | -0.013094 | 0.046536 | 21.905 | No |
| rs7996764 | 13 | 44977216 | C/T | 0.020456 | 0.004078 | -0.017272 | 0.008272 | -0.021219 | 0.007698 | -0.016697 | 0.022095 | 0.046152 | 0.045301 | -0.012062 | 0.042371 | 25.162 | No |
| rs190319 | 16 | 57935085 | C/T | 0.012842 | 0.002780 | -0.012093 | 0.005533 | -0.012826 | 0.005162 | 0.001486 | 0.014991 | -0.029271 | 0.030313 | 0.026354 | 0.028213 | 21.339 | No |
| rs2232864 | 22 | 24895952 | T/C | -0.037704 | 0.008113 | 0.047794 | 0.015810 | 0.024215 | 0.014277 | -0.052745 | 0.043333 | 0.036611 | 0.085508 | 0.048091 | 0.078017 | 21.598 | No |

### Educational attainment

**Table S271:** Educational attainment → Age at first birth (8 SNPs, 0 at the stricter selection threshold)

| | | | | Exposure | | | | | | Outcome | | | | | | | |
|---|---|---|---|---|---|---|---|---|---|---|---|---|---|---|---|---|---|
| SNP | Chr | Position (bp) | EA/OA | $\hat{\gamma}_o$ | SE | $\hat{\gamma}_f$ | SE | $\hat{\gamma}_m$ | SE | $\hat{\beta}_o$ | SE | $\hat{\beta}_f$ | SE | $\hat{\beta}_m$ | SE | $F$ | Strict |
| rs1515621 | 3 | 174527965 | G/A | -0.051303 | 0.010299 | 0.073583 | 0.020637 | 0.020895 | 0.018896 | -0.029877 | 0.017629 | -0.001449 | 0.036105 | 0.060888 | 0.032900 | 24.814 | No |
| rs13109789 | 4 | 18957245 | C/G | -0.049015 | 0.009846 | 0.033181 | 0.019755 | 0.051187 | 0.018449 | 0.007299 | 0.016528 | -0.027944 | 0.034263 | -0.003234 | 0.031592 | 24.782 | No |
| rs4585328 | 4 | 115534816 | G/T | -0.048201 | 0.010272 | 0.028767 | 0.020453 | 0.062807 | 0.019041 | 0.000526 | 0.017151 | -0.051346 | 0.035939 | 0.066720 | 0.033338 | 22.019 | No |
| rs112979404 | 4 | 134332765 | A/T | 0.147903 | 0.032261 | -0.155838 | 0.062997 | -0.134160 | 0.060184 | 0.062345 | 0.053350 | -0.109477 | 0.108772 | -0.002968 | 0.103040 | 21.018 | No |
| rs149282110 | 6 | 98477430 | A/G | -0.125094 | 0.025948 | 0.079747 | 0.054004 | 0.148608 | 0.050937 | 0.018971 | 0.044038 | -0.045569 | 0.091298 | 0.023696 | 0.085736 | 23.242 | No |
| rs117864200 | 8 | 52323908 | G/A | -0.147542 | 0.030384 | 0.098388 | 0.060397 | 0.157579 | 0.057046 | -0.025810 | 0.049736 | -0.069773 | 0.106590 | 0.120599 | 0.102156 | 23.580 | No |
| rs16920507 | 9 | 4048861 | C/A | -0.147414 | 0.031270 | 0.174703 | 0.060903 | 0.075909 | 0.056731 | 0.004405 | 0.051972 | 0.016962 | 0.106951 | -0.032683 | 0.097244 | 22.224 | No |
| rs35733467 | 11 | 72271397 | G/C | -0.053806 | 0.011615 | 0.042505 | 0.022984 | 0.053777 | 0.021190 | -0.001015 | 0.019656 | 0.009291 | 0.040494 | -0.000834 | 0.037305 | 21.460 | No |

**Table S272:** Educational attainment → Age at menarche (8 SNPs, 0 at the stricter selection threshold)

| | | | | Exposure | | | | | | Outcome | | | | | | | |
|---|---|---|---|---|---|---|---|---|---|---|---|---|---|---|---|---|---|
| SNP | Chr | Position (bp) | EA/OA | $\hat{\gamma}_o$ | SE | $\hat{\gamma}_f$ | SE | $\hat{\gamma}_m$ | SE | $\hat{\beta}_o$ | SE | $\hat{\beta}_f$ | SE | $\hat{\beta}_m$ | SE | $F$ | Strict |
| rs1515621 | 3 | 174527965 | G/A | -0.051303 | 0.010299 | 0.073583 | 0.020637 | 0.020895 | 0.018896 | 0.028040 | 0.014985 | -0.031754 | 0.029855 | -0.022178 | 0.027005 | 24.814 | No |
| rs13109789 | 4 | 18957245 | C/G | -0.049015 | 0.009846 | 0.033181 | 0.019755 | 0.051187 | 0.018449 | -0.004602 | 0.014234 | 0.000708 | 0.028231 | -0.003951 | 0.026026 | 24.782 | No |
| rs4585328 | 4 | 115534816 | G/T | -0.048201 | 0.010272 | 0.028767 | 0.020453 | 0.062807 | 0.019041 | -0.008899 | 0.014756 | 0.006344 | 0.029389 | 0.016794 | 0.027012 | 22.019 | No |
| rs112979404 | 4 | 134332765 | A/T | 0.147903 | 0.032261 | -0.155838 | 0.062997 | -0.134160 | 0.060184 | -0.082586 | 0.046342 | 0.087617 | 0.091398 | 0.056511 | 0.085251 | 21.018 | No |
| rs149282110 | 6 | 98477430 | A/G | -0.125094 | 0.025948 | 0.079747 | 0.054004 | 0.148608 | 0.050937 | 0.005950 | 0.037421 | -0.074303 | 0.075697 | 0.062520 | 0.070776 | 23.242 | No |
| rs117864200 | 8 | 52323908 | G/A | -0.147542 | 0.030384 | 0.098388 | 0.060397 | 0.157579 | 0.057046 | 0.004088 | 0.043065 | -0.008799 | 0.086358 | -0.014250 | 0.082978 | 23.580 | No |
| rs16920507 | 9 | 4048861 | C/A | -0.147414 | 0.031270 | 0.174703 | 0.060903 | 0.075909 | 0.056731 | 0.001112 | 0.044202 | -0.009063 | 0.087135 | 0.007173 | 0.079037 | 22.224 | No |
| rs35733467 | 11 | 72271397 | G/C | -0.053806 | 0.011615 | 0.042505 | 0.022984 | 0.053777 | 0.021190 | -0.015594 | 0.016787 | 0.039030 | 0.033122 | 0.003065 | 0.030441 | 21.460 | No |

**Table S273:** Educational attainment → Asthma (8 SNPs, 0 at the stricter selection threshold)

| | | | | Exposure | | | | | | Outcome | | | | | | | |
|---|---|---|---|---|---|---|---|---|---|---|---|---|---|---|---|---|---|
| SNP | Chr | Position (bp) | EA/OA | $\hat{\gamma}_o$ | SE | $\hat{\gamma}_f$ | SE | $\hat{\gamma}_m$ | SE | $\hat{\beta}_o$ | SE | $\hat{\beta}_f$ | SE | $\hat{\beta}_m$ | SE | $F$ | Strict |
| rs1515621 | 3 | 174527965 | G/A | -0.051303 | 0.010299 | 0.073583 | 0.020637 | 0.020895 | 0.018896 | -0.000960 | 0.004230 | 0.003127 | 0.008452 | 0.001676 | 0.007692 | 24.814 | No |
| rs13109789 | 4 | 18957245 | C/G | -0.049015 | 0.009846 | 0.033181 | 0.019755 | 0.051187 | 0.018449 | 0.000443 | 0.003998 | -0.009250 | 0.008060 | 0.007754 | 0.007505 | 24.782 | No |
| rs4585328 | 4 | 115534816 | G/T | -0.048201 | 0.010272 | 0.028767 | 0.020453 | 0.062807 | 0.019041 | -0.008948 | 0.004164 | 0.001276 | 0.008342 | 0.013538 | 0.007745 | 22.019 | No |
| rs112979404 | 4 | 134332765 | A/T | 0.147903 | 0.032261 | -0.155838 | 0.062997 | -0.134160 | 0.060184 | 0.001999 | 0.013084 | 0.008611 | 0.025636 | -0.006584 | 0.024438 | 21.018 | No |
| rs149282110 | 6 | 98477430 | A/G | -0.125094 | 0.025948 | 0.079747 | 0.054004 | 0.148608 | 0.050937 | 0.000135 | 0.010544 | -0.001135 | 0.021952 | 0.003682 | 0.020671 | 23.242 | No |
| rs117864200 | 8 | 52323908 | G/A | -0.147542 | 0.030384 | 0.098388 | 0.060397 | 0.157579 | 0.057046 | 0.013035 | 0.012300 | -0.010621 | 0.024714 | -0.009562 | 0.023236 | 23.580 | No |
| rs16920507 | 9 | 4048861 | C/A | -0.147414 | 0.031270 | 0.174703 | 0.060903 | 0.075909 | 0.056731 | 0.010122 | 0.012683 | -0.054131 | 0.024848 | 0.031651 | 0.023082 | 22.224 | No |
| rs35733467 | 11 | 72271397 | G/C | -0.053806 | 0.011615 | 0.042505 | 0.022984 | 0.053777 | 0.021190 | -0.004963 | 0.004751 | 0.012118 | 0.009392 | -0.005147 | 0.008629 | 21.460 | No |

**Table S274:** Educational attainment → BMI (8 SNPs, 0 at the stricter selection threshold)

| | | | | Exposure | | | | | | Outcome | | | | | | | |
|---|---|---|---|---|---|---|---|---|---|---|---|---|---|---|---|---|---|
| SNP | Chr | Position (bp) | EA/OA | $\hat{\gamma}_o$ | SE | $\hat{\gamma}_f$ | SE | $\hat{\gamma}_m$ | SE | $\hat{\beta}_o$ | SE | $\hat{\beta}_f$ | SE | $\hat{\beta}_m$ | SE | $F$ | Strict |
| rs1515621 | 3 | 174527965 | G/A | -0.051303 | 0.010299 | 0.073583 | 0.020637 | 0.020895 | 0.018896 | 0.001034 | 0.010903 | 0.016792 | 0.022025 | -0.005013 | 0.020110 | 24.814 | No |
| rs13109789 | 4 | 18957245 | C/G | -0.049015 | 0.009846 | 0.033181 | 0.019755 | 0.051187 | 0.018449 | 0.021292 | 0.010373 | 0.003704 | 0.021059 | -0.024848 | 0.019651 | 24.782 | No |
| rs4585328 | 4 | 115534816 | G/T | -0.048201 | 0.010272 | 0.028767 | 0.020453 | 0.062807 | 0.019041 | -0.000708 | 0.010824 | 0.006440 | 0.021804 | -0.006391 | 0.020271 | 22.019 | No |
| rs112979404 | 4 | 134332765 | A/T | 0.147903 | 0.032261 | -0.155838 | 0.062997 | -0.134160 | 0.060184 | -0.014736 | 0.033917 | -0.060884 | 0.067038 | 0.113007 | 0.064035 | 21.018 | No |
| rs149282110 | 6 | 98477430 | A/G | -0.125094 | 0.025948 | 0.079747 | 0.054004 | 0.148608 | 0.050937 | 0.063314 | 0.027387 | -0.051540 | 0.057443 | -0.071960 | 0.054141 | 23.242 | No |
| rs117864200 | 8 | 52323908 | G/A | -0.147542 | 0.030384 | 0.098388 | 0.060397 | 0.157579 | 0.057046 | 0.032133 | 0.032094 | 0.005801 | 0.064802 | -0.032292 | 0.060952 | 23.580 | No |
| rs16920507 | 9 | 4048861 | C/A | -0.147414 | 0.031270 | 0.174703 | 0.060903 | 0.075909 | 0.056731 | -0.006866 | 0.032987 | 0.030402 | 0.064932 | -0.009804 | 0.060404 | 22.224 | No |
| rs35733467 | 11 | 72271397 | G/C | -0.053806 | 0.011615 | 0.042505 | 0.022984 | 0.053777 | 0.021190 | 0.007472 | 0.012290 | 0.004546 | 0.024539 | -0.017551 | 0.022575 | 21.460 | No |

**Table S275:** Educational attainment → Cigarettes per day (8 SNPs, 0 at the stricter selection threshold)

| | | | | Exposure | | | | | | Outcome | | | | | | | |
|---|---|---|---|---|---|---|---|---|---|---|---|---|---|---|---|---|---|
| SNP | Chr | Position (bp) | EA/OA | $\hat{\gamma}_o$ | SE | $\hat{\gamma}_f$ | SE | $\hat{\gamma}_m$ | SE | $\hat{\beta}_o$ | SE | $\hat{\beta}_f$ | SE | $\hat{\beta}_m$ | SE | $F$ | Strict |
| rs1515621 | 3 | 174527965 | G/A | -0.051303 | 0.010299 | 0.073583 | 0.020637 | 0.020895 | 0.018896 | -0.006739 | 0.020492 | 0.031838 | 0.043334 | -0.022964 | 0.038959 | 24.814 | No |
| rs13109789 | 4 | 18957245 | C/G | -0.049015 | 0.009846 | 0.033181 | 0.019755 | 0.051187 | 0.018449 | 0.004895 | 0.019298 | -0.022583 | 0.041194 | 0.014108 | 0.038824 | 24.782 | No |
| rs4585328 | 4 | 115534816 | G/T | -0.048201 | 0.010272 | 0.028767 | 0.020453 | 0.062807 | 0.019041 | 0.000761 | 0.020206 | 0.055429 | 0.042997 | -0.054631 | 0.040083 | 22.019 | No |
| rs112979404 | 4 | 134332765 | A/T | 0.147903 | 0.032261 | -0.155838 | 0.062997 | -0.134160 | 0.060184 | -0.015824 | 0.064015 | -0.013548 | 0.125360 | 0.039876 | 0.117255 | 21.018 | No |
| rs149282110 | 6 | 98477430 | A/G | -0.125094 | 0.025948 | 0.079747 | 0.054004 | 0.148608 | 0.050937 | 0.049107 | 0.050449 | -0.091154 | 0.116130 | 0.017089 | 0.107896 | 23.242 | No |
| rs117864200 | 8 | 52323908 | G/A | -0.147542 | 0.030384 | 0.098388 | 0.060397 | 0.157579 | 0.057046 | 0.055810 | 0.059108 | -0.187020 | 0.124602 | 0.084650 | 0.117362 | 23.580 | No |
| rs16920507 | 9 | 4048861 | C/A | -0.147414 | 0.031270 | 0.174703 | 0.060903 | 0.075909 | 0.056731 | 0.014088 | 0.062838 | -0.022609 | 0.128911 | 0.028857 | 0.123422 | 22.224 | No |
| rs35733467 | 11 | 72271397 | G/C | -0.053806 | 0.011615 | 0.042505 | 0.022984 | 0.053777 | 0.021190 | 0.004737 | 0.023022 | 0.062297 | 0.048567 | -0.063622 | 0.044489 | 21.460 | No |

**Table S276:** Educational attainment → Cognitive performance (8 SNPs, 0 at the stricter selection threshold)

| | | | | Exposure | | | | | | Outcome | | | | | | | |
|---|---|---|---|---|---|---|---|---|---|---|---|---|---|---|---|---|---|
| SNP | Chr | Position (bp) | EA/OA | $\hat{\gamma}_o$ | SE | $\hat{\gamma}_f$ | SE | $\hat{\gamma}_m$ | SE | $\hat{\beta}_o$ | SE | $\hat{\beta}_f$ | SE | $\hat{\beta}_m$ | SE | $F$ | Strict |
| rs1515621 | 3 | 174527965 | G/A | -0.051303 | 0.010299 | 0.073583 | 0.020637 | 0.020895 | 0.018896 | 0.008024 | 0.017540 | -0.049225 | 0.034447 | 0.020427 | 0.031978 | 24.814 | No |
| rs13109789 | 4 | 18957245 | C/G | -0.049015 | 0.009846 | 0.033181 | 0.019755 | 0.051187 | 0.018449 | -0.015420 | 0.016742 | -0.030156 | 0.033525 | 0.053671 | 0.031301 | 24.782 | No |
| rs4585328 | 4 | 115534816 | G/T | -0.048201 | 0.010272 | 0.028767 | 0.020453 | 0.062807 | 0.019041 | -0.031100 | 0.017669 | 0.015963 | 0.034618 | 0.037917 | 0.032449 | 22.019 | No |
| rs112979404 | 4 | 134332765 | A/T | 0.147903 | 0.032261 | -0.155838 | 0.062997 | -0.134160 | 0.060184 | 0.045327 | 0.056875 | 0.016210 | 0.106623 | -0.090656 | 0.104712 | 21.018 | No |
| rs149282110 | 6 | 98477430 | A/G | -0.125094 | 0.025948 | 0.079747 | 0.054004 | 0.148608 | 0.050937 | -0.031184 | 0.045427 | 0.027169 | 0.088422 | 0.005743 | 0.087811 | 23.242 | No |
| rs117864200 | 8 | 52323908 | G/A | -0.147542 | 0.030384 | 0.098388 | 0.060397 | 0.157579 | 0.057046 | -0.068311 | 0.051245 | 0.025675 | 0.101521 | 0.039301 | 0.096923 | 23.580 | No |
| rs16920507 | 9 | 4048861 | C/A | -0.147414 | 0.031270 | 0.174703 | 0.060903 | 0.075909 | 0.056731 | 0.025386 | 0.052879 | 0.068219 | 0.101656 | -0.127325 | 0.092821 | 22.224 | No |
| rs35733467 | 11 | 72271397 | G/C | -0.053806 | 0.011615 | 0.042505 | 0.022984 | 0.053777 | 0.021190 | -0.030782 | 0.019639 | 0.014362 | 0.038808 | 0.036434 | 0.035840 | 21.460 | No |

**Table S277:** Educational attainment $\rightarrow$ Depressive symptoms (8 SNPs, 0 at the stricter selection threshold)

| | | | | Exposure | | | | | | Outcome | | | | | | | |
|---|---|---|---|---|---|---|---|---|---|---|---|---|---|---|---|---|---|
| SNP | Chr | Position (bp) | EA/OA | $\hat{\gamma}_o$ | SE | $\hat{\gamma}_f$ | SE | $\hat{\gamma}_m$ | SE | $\hat{\beta}_o$ | SE | $\hat{\beta}_f$ | SE | $\hat{\beta}_m$ | SE | $F$ | Strict |
| rs1515621 | 3 | 174527965 | G/A | -0.051303 | 0.010299 | 0.073583 | 0.020637 | 0.020895 | 0.018896 | -0.008456 | 0.011759 | 0.020538 | 0.023475 | 0.002181 | 0.021327 | 24.814 | No |
| rs13109789 | 4 | 18957245 | C/G | -0.049015 | 0.009846 | 0.033181 | 0.019755 | 0.051187 | 0.018449 | 0.040920 | 0.011133 | -0.031676 | 0.022393 | -0.042853 | 0.020844 | 24.782 | No |
| rs4585328 | 4 | 115534816 | G/T | -0.048201 | 0.010272 | 0.028767 | 0.020453 | 0.062807 | 0.019041 | 0.017532 | 0.011590 | -0.026895 | 0.023178 | -0.004726 | 0.021519 | 22.019 | No |
| rs112979404 | 4 | 134332765 | A/T | 0.147903 | 0.032261 | -0.155838 | 0.062997 | -0.134160 | 0.060184 | -0.066486 | 0.036412 | 0.061435 | 0.072011 | 0.080190 | 0.069490 | 21.018 | No |
| rs149282110 | 6 | 98477430 | A/G | -0.125094 | 0.025948 | 0.079747 | 0.054004 | 0.148608 | 0.050937 | -0.013145 | 0.029369 | 0.056236 | 0.060954 | -0.031644 | 0.057368 | 23.242 | No |
| rs117864200 | 8 | 52323908 | G/A | -0.147542 | 0.030384 | 0.098388 | 0.060397 | 0.157579 | 0.057046 | 0.083817 | 0.034328 | -0.095587 | 0.068853 | -0.054676 | 0.064720 | 23.580 | No |
| rs16920507 | 9 | 4048861 | C/A | -0.147414 | 0.031270 | 0.174703 | 0.060903 | 0.075909 | 0.056731 | -0.081991 | 0.035169 | 0.085951 | 0.068339 | 0.094703 | 0.063303 | 22.224 | No |
| rs35733467 | 11 | 72271397 | G/C | -0.053806 | 0.011615 | 0.042505 | 0.022984 | 0.053777 | 0.021190 | -0.010825 | 0.013236 | -0.015249 | 0.026257 | 0.023764 | 0.024068 | 21.460 | No |

**Table S278:** Educational attainment $\rightarrow$ Diastolic blood pressure (8 SNPs, 0 at the stricter selection threshold)

| | | | | Exposure | | | | | | Outcome | | | | | | | |
|---|---|---|---|---|---|---|---|---|---|---|---|---|---|---|---|---|---|
| SNP | Chr | Position (bp) | EA/OA | $\hat{\gamma}_o$ | SE | $\hat{\gamma}_f$ | SE | $\hat{\gamma}_m$ | SE | $\hat{\beta}_o$ | SE | $\hat{\beta}_f$ | SE | $\hat{\beta}_m$ | SE | $F$ | Strict |
| rs1515621 | 3 | 174527965 | G/A | -0.051303 | 0.010299 | 0.073583 | 0.020637 | 0.020895 | 0.018896 | 0.006165 | 0.011294 | 0.004097 | 0.022879 | -0.013315 | 0.020865 | 24.814 | No |
| rs13109789 | 4 | 18957245 | C/G | -0.049015 | 0.009846 | 0.033181 | 0.019755 | 0.051187 | 0.018449 | 0.007600 | 0.010721 | 0.012641 | 0.021833 | -0.029527 | 0.020364 | 24.782 | No |
| rs4585328 | 4 | 115534816 | G/T | -0.048201 | 0.010272 | 0.028767 | 0.020453 | 0.062807 | 0.019041 | 0.002561 | 0.011174 | 0.001958 | 0.022604 | -0.014439 | 0.021015 | 22.019 | No |
| rs112979404 | 4 | 134332765 | A/T | 0.147903 | 0.032261 | -0.155838 | 0.062997 | -0.134160 | 0.060184 | 0.006632 | 0.035072 | -0.075904 | 0.069270 | 0.080074 | 0.066079 | 21.018 | No |
| rs149282110 | 6 | 98477430 | A/G | -0.125094 | 0.025948 | 0.079747 | 0.054004 | 0.148608 | 0.050937 | 0.031178 | 0.028236 | -0.053531 | 0.059582 | 0.029622 | 0.056179 | 23.242 | No |
| rs117864200 | 8 | 52323908 | G/A | -0.147542 | 0.030384 | 0.098388 | 0.060397 | 0.157579 | 0.057046 | -0.016561 | 0.033056 | 0.050151 | 0.066780 | -0.037713 | 0.063028 | 23.580 | No |
| rs16920507 | 9 | 4048861 | C/A | -0.147414 | 0.031270 | 0.174703 | 0.060903 | 0.075909 | 0.056731 | 0.027487 | 0.034106 | -0.126419 | 0.067375 | 0.059198 | 0.062690 | 22.224 | No |
| rs35733467 | 11 | 72271397 | G/C | -0.053806 | 0.011615 | 0.042505 | 0.022984 | 0.053777 | 0.021190 | -0.002241 | 0.012699 | -0.016581 | 0.025415 | 0.014088 | 0.023383 | 21.460 | No |

**Table S279:** Educational attainment $\rightarrow$ Drinks per week (8 SNPs, 0 at the stricter selection threshold)

| | | | | Exposure | | | | | | Outcome | | | | | | | |
|---|---|---|---|---|---|---|---|---|---|---|---|---|---|---|---|---|---|
| SNP | Chr | Position (bp) | EA/OA | $\hat{\gamma}_o$ | SE | $\hat{\gamma}_f$ | SE | $\hat{\gamma}_m$ | SE | $\hat{\beta}_o$ | SE | $\hat{\beta}_f$ | SE | $\hat{\beta}_m$ | SE | $F$ | Strict |
| rs1515621 | 3 | 174527965 | G/A | -0.051303 | 0.010299 | 0.073583 | 0.020637 | 0.020895 | 0.018896 | 0.001075 | 0.019953 | 0.001009 | 0.041406 | 0.004481 | 0.038002 | 24.814 | No |
| rs13109789 | 4 | 18957245 | C/G | -0.049015 | 0.009846 | 0.033181 | 0.019755 | 0.051187 | 0.018449 | 0.012364 | 0.018938 | -0.012188 | 0.039107 | -0.022613 | 0.036408 | 24.782 | No |
| rs4585328 | 4 | 115534816 | G/T | -0.048201 | 0.010272 | 0.028767 | 0.020453 | 0.062807 | 0.019041 | 0.001650 | 0.019641 | 0.008724 | 0.038701 | -0.020753 | 0.035960 | 22.019 | No |
| rs112979404 | 4 | 134332765 | A/T | 0.147903 | 0.032261 | -0.155838 | 0.062997 | -0.134160 | 0.060184 | 0.195097 | 0.062519 | -0.205797 | 0.131024 | -0.182502 | 0.120582 | 21.018 | No |
| rs149282110 | 6 | 98477430 | A/G | -0.125094 | 0.025948 | 0.079747 | 0.054004 | 0.148608 | 0.050937 | -0.091637 | 0.050600 | 0.057516 | 0.105616 | 0.081416 | 0.099315 | 23.242 | No |
| rs117864200 | 8 | 52323908 | G/A | -0.147542 | 0.030384 | 0.098388 | 0.060397 | 0.157579 | 0.057046 | -0.031742 | 0.056024 | 0.024610 | 0.113986 | 0.000298 | 0.106442 | 23.580 | No |
| rs16920507 | 9 | 4048861 | C/A | -0.147414 | 0.031270 | 0.174703 | 0.060903 | 0.075909 | 0.056731 | 0.033268 | 0.058700 | 0.133930 | 0.122440 | -0.189483 | 0.111452 | 22.224 | No |
| rs35733467 | 11 | 72271397 | G/C | -0.053806 | 0.011615 | 0.042505 | 0.022984 | 0.053777 | 0.021190 | -0.008994 | 0.022304 | 0.003092 | 0.044105 | 0.011799 | 0.040795 | 21.460 | No |

**Table S280:** Educational attainment → Eczema (8 SNPs, 0 at the stricter selection threshold)

| | | | | Exposure | | | | | | Outcome | | | | | | | |
|---|---|---|---|---|---|---|---|---|---|---|---|---|---|---|---|---|---|
| SNP | Chr | Position (bp) | EA/OA | $\hat{\gamma}_o$ | SE | $\hat{\gamma}_f$ | SE | $\hat{\gamma}_m$ | SE | $\hat{\beta}_o$ | SE | $\hat{\beta}_f$ | SE | $\hat{\beta}_m$ | SE | $F$ | Strict |
| rs1515621 | 3 | 174527965 | G/A | -0.051303 | 0.010299 | 0.073583 | 0.020637 | 0.020895 | 0.018896 | -0.000455 | 0.002098 | 0.001956 | 0.004198 | -0.001319 | 0.003815 | 24.814 | No |
| rs13109789 | 4 | 18957245 | C/G | -0.049015 | 0.009846 | 0.033181 | 0.019755 | 0.051187 | 0.018449 | -0.002065 | 0.001984 | -0.002556 | 0.004005 | 0.006198 | 0.003728 | 24.782 | No |
| rs4585328 | 4 | 115534816 | G/T | -0.048201 | 0.010272 | 0.028767 | 0.020453 | 0.062807 | 0.019041 | 0.002415 | 0.002068 | -0.007292 | 0.004132 | 0.001787 | 0.003844 | 22.019 | No |
| rs112979404 | 4 | 134332765 | A/T | 0.147903 | 0.032261 | -0.155838 | 0.062997 | -0.134160 | 0.060184 | 0.001534 | 0.006523 | -0.010352 | 0.012766 | 0.007841 | 0.012017 | 21.018 | No |
| rs149282110 | 6 | 98477430 | A/G | -0.125094 | 0.025948 | 0.079747 | 0.054004 | 0.148608 | 0.050937 | -0.000937 | 0.005267 | 0.011421 | 0.011080 | -0.007506 | 0.010409 | 23.242 | No |
| rs117864200 | 8 | 52323908 | G/A | -0.147542 | 0.030384 | 0.098388 | 0.060397 | 0.157579 | 0.057046 | 0.000155 | 0.006155 | 0.010040 | 0.012405 | -0.007823 | 0.011537 | 23.580 | No |
| rs16920507 | 9 | 4048861 | C/A | -0.147414 | 0.031270 | 0.174703 | 0.060903 | 0.075909 | 0.056731 | -0.004260 | 0.006263 | 0.009148 | 0.012219 | -0.000723 | 0.011396 | 22.224 | No |
| rs35733467 | 11 | 72271397 | G/C | -0.053806 | 0.011615 | 0.042505 | 0.022984 | 0.053777 | 0.021190 | 0.001222 | 0.002356 | 0.004648 | 0.004649 | -0.008012 | 0.004261 | 21.460 | No |

**Table S281:** Educational attainment → Ever smoked (8 SNPs, 0 at the stricter selection threshold)

| | | | | Exposure | | | | | | Outcome | | | | | | | |
|---|---|---|---|---|---|---|---|---|---|---|---|---|---|---|---|---|---|
| SNP | Chr | Position (bp) | EA/OA | $\hat{\gamma}_o$ | SE | $\hat{\gamma}_f$ | SE | $\hat{\gamma}_m$ | SE | $\hat{\beta}_o$ | SE | $\hat{\beta}_f$ | SE | $\hat{\beta}_m$ | SE | $F$ | Strict |
| rs1515621 | 3 | 174527965 | G/A | -0.051303 | 0.010299 | 0.073583 | 0.020637 | 0.020895 | 0.018896 | 0.010052 | 0.005564 | -0.007511 | 0.011248 | -0.012122 | 0.010254 | 24.814 | No |
| rs13109789 | 4 | 18957245 | C/G | -0.049015 | 0.009846 | 0.033181 | 0.019755 | 0.051187 | 0.018449 | -0.002232 | 0.005272 | 0.004663 | 0.010730 | 0.000425 | 0.010002 | 24.782 | No |
| rs4585328 | 4 | 115534816 | G/T | -0.048201 | 0.010272 | 0.028767 | 0.020453 | 0.062807 | 0.019041 | 0.003270 | 0.005495 | -0.015390 | 0.011117 | 0.009472 | 0.010327 | 22.019 | No |
| rs112979404 | 4 | 134332765 | A/T | 0.147903 | 0.032261 | -0.155838 | 0.062997 | -0.134160 | 0.060184 | 0.000616 | 0.017217 | 0.004666 | 0.034172 | 0.004198 | 0.032618 | 21.018 | No |
| rs149282110 | 6 | 98477430 | A/G | -0.125094 | 0.025948 | 0.079747 | 0.054004 | 0.148608 | 0.050937 | -0.031814 | 0.013921 | 0.045491 | 0.029224 | -0.006006 | 0.027567 | 23.242 | No |
| rs117864200 | 8 | 52323908 | G/A | -0.147542 | 0.030384 | 0.098388 | 0.060397 | 0.157579 | 0.057046 | 0.027752 | 0.016271 | -0.038259 | 0.033012 | -0.005327 | 0.031074 | 23.580 | No |
| rs16920507 | 9 | 4048861 | C/A | -0.147414 | 0.031270 | 0.174703 | 0.060903 | 0.075909 | 0.056731 | 0.023510 | 0.016741 | 0.014863 | 0.033152 | -0.060390 | 0.030744 | 22.224 | No |
| rs35733467 | 11 | 72271397 | G/C | -0.053806 | 0.011615 | 0.042505 | 0.022984 | 0.053777 | 0.021190 | 0.002587 | 0.006257 | 0.015655 | 0.012516 | -0.020759 | 0.011508 | 21.460 | No |

**Table S282:** Educational attainment → Ever used cannabis (8 SNPs, 0 at the stricter selection threshold)

| | | | | Exposure | | | | | | Outcome | | | | | | | |
|---|---|---|---|---|---|---|---|---|---|---|---|---|---|---|---|---|---|
| SNP | Chr | Position (bp) | EA/OA | $\hat{\gamma}_o$ | SE | $\hat{\gamma}_f$ | SE | $\hat{\gamma}_m$ | SE | $\hat{\beta}_o$ | SE | $\hat{\beta}_f$ | SE | $\hat{\beta}_m$ | SE | $F$ | Strict |
| rs1515621 | 3 | 174527965 | G/A | -0.051303 | 0.010299 | 0.073583 | 0.020637 | 0.020895 | 0.018896 | 0.006678 | 0.007778 | 0.000569 | 0.016198 | -0.011488 | 0.014873 | 24.814 | No |
| rs13109789 | 4 | 18957245 | C/G | -0.049015 | 0.009846 | 0.033181 | 0.019755 | 0.051187 | 0.018449 | 0.005427 | 0.007390 | 0.010200 | 0.015318 | -0.015605 | 0.014264 | 24.782 | No |
| rs4585328 | 4 | 115534816 | G/T | -0.048201 | 0.010272 | 0.028767 | 0.020453 | 0.062807 | 0.019041 | -0.010928 | 0.007661 | 0.023105 | 0.015142 | 0.002291 | 0.014075 | 22.019 | No |
| rs112979404 | 4 | 134332765 | A/T | 0.147903 | 0.032261 | -0.155838 | 0.062997 | -0.134160 | 0.060184 | 0.001983 | 0.024384 | -0.012780 | 0.051262 | 0.007703 | 0.047187 | 21.018 | No |
| rs149282110 | 6 | 98477430 | A/G | -0.125094 | 0.025948 | 0.079747 | 0.054004 | 0.148608 | 0.050937 | -0.025052 | 0.019758 | 0.047729 | 0.041380 | -0.006197 | 0.039052 | 23.242 | No |
| rs117864200 | 8 | 52323908 | G/A | -0.147542 | 0.030384 | 0.098388 | 0.060397 | 0.157579 | 0.057046 | -0.008269 | 0.021835 | 0.024208 | 0.044573 | -0.000954 | 0.041650 | 23.580 | No |
| rs16920507 | 9 | 4048861 | C/A | -0.147414 | 0.031270 | 0.174703 | 0.060903 | 0.075909 | 0.056731 | 0.035913 | 0.022905 | -0.102037 | 0.047902 | 0.047792 | 0.043610 | 22.224 | No |
| rs35733467 | 11 | 72271397 | G/C | -0.053806 | 0.011615 | 0.042505 | 0.022984 | 0.053777 | 0.021190 | -0.013678 | 0.008699 | 0.003664 | 0.017256 | 0.018989 | 0.015970 | 21.460 | No |

**Table S283:** Educational attainment → $FEV_1$ (8 SNPs, 0 at the stricter selection threshold)

| | | | | Exposure | | | | | | Outcome | | | | | | | |
|---|---|---|---|---|---|---|---|---|---|---|---|---|---|---|---|---|---|
| SNP | Chr | Position (bp) | EA/OA | $\hat{\gamma}_o$ | SE | $\hat{\gamma}_f$ | SE | $\hat{\gamma}_m$ | SE | $\hat{\beta}_o$ | SE | $\hat{\beta}_f$ | SE | $\hat{\beta}_m$ | SE | $F$ | Strict |
| rs1515621 | 3 | 174527965 | G/A | -0.051303 | 0.010299 | 0.073583 | 0.020637 | 0.020895 | 0.018896 | 0.025807 | 0.010500 | -0.015709 | 0.021074 | -0.036194 | 0.019195 | 24.814 | No |
| rs13109789 | 4 | 18957245 | C/G | -0.049015 | 0.009846 | 0.033181 | 0.019755 | 0.051187 | 0.018449 | 0.001402 | 0.009956 | 0.007870 | 0.020043 | -0.006141 | 0.018665 | 24.782 | No |
| rs4585328 | 4 | 115534816 | G/T | -0.048201 | 0.010272 | 0.028767 | 0.020453 | 0.062807 | 0.019041 | 0.009824 | 0.010382 | 0.006109 | 0.020869 | -0.028450 | 0.019329 | 22.019 | No |
| rs112979404 | 4 | 134332765 | A/T | 0.147903 | 0.032261 | -0.155838 | 0.062997 | -0.134160 | 0.060184 | 0.027687 | 0.032701 | -0.074270 | 0.064203 | 0.017248 | 0.061143 | 21.018 | No |
| rs149282110 | 6 | 98477430 | A/G | -0.125094 | 0.025948 | 0.079747 | 0.054004 | 0.148608 | 0.050937 | -0.072993 | 0.026355 | 0.056096 | 0.055054 | 0.105719 | 0.052181 | 23.242 | No |
| rs117864200 | 8 | 52323908 | G/A | -0.147542 | 0.030384 | 0.098388 | 0.060397 | 0.157579 | 0.057046 | -0.037967 | 0.030668 | -0.025891 | 0.061252 | 0.087454 | 0.057425 | 23.580 | No |
| rs16920507 | 9 | 4048861 | C/A | -0.147414 | 0.031270 | 0.174703 | 0.060903 | 0.075909 | 0.056731 | 0.049225 | 0.031695 | -0.003339 | 0.061502 | -0.093395 | 0.057279 | 22.224 | No |
| rs35733467 | 11 | 72271397 | G/C | -0.053806 | 0.011615 | 0.042505 | 0.022984 | 0.053777 | 0.021190 | -0.003623 | 0.011807 | -0.017753 | 0.023461 | 0.031494 | 0.021512 | 21.460 | No |

**Table S284:** Educational attainment → Hay fever (8 SNPs, 0 at the stricter selection threshold)

| | | | | Exposure | | | | | | Outcome | | | | | | | |
|---|---|---|---|---|---|---|---|---|---|---|---|---|---|---|---|---|---|
| SNP | Chr | Position (bp) | EA/OA | $\hat{\gamma}_o$ | SE | $\hat{\gamma}_f$ | SE | $\hat{\gamma}_m$ | SE | $\hat{\beta}_o$ | SE | $\hat{\beta}_f$ | SE | $\hat{\beta}_m$ | SE | $F$ | Strict |
| rs1515621 | 3 | 174527965 | G/A | -0.051303 | 0.010299 | 0.073583 | 0.020637 | 0.020895 | 0.018896 | 0.001495 | 0.004574 | -0.000987 | 0.009342 | -0.003234 | 0.008561 | 24.814 | No |
| rs13109789 | 4 | 18957245 | C/G | -0.049015 | 0.009846 | 0.033181 | 0.019755 | 0.051187 | 0.018449 | -0.001945 | 0.004325 | -0.016939 | 0.008898 | 0.018037 | 0.008320 | 24.782 | No |
| rs4585328 | 4 | 115534816 | G/T | -0.048201 | 0.010272 | 0.028767 | 0.020453 | 0.062807 | 0.019041 | -0.004124 | 0.004502 | 0.007423 | 0.009187 | 0.002689 | 0.008575 | 22.019 | No |
| rs112979404 | 4 | 134332765 | A/T | 0.147903 | 0.032261 | -0.155838 | 0.062997 | -0.134160 | 0.060184 | -0.004597 | 0.014090 | 0.008240 | 0.028030 | -0.002432 | 0.027124 | 21.018 | No |
| rs149282110 | 6 | 98477430 | A/G | -0.125094 | 0.025948 | 0.079747 | 0.054004 | 0.148608 | 0.050937 | -0.001912 | 0.011559 | -0.017911 | 0.024620 | 0.027866 | 0.023094 | 23.242 | No |
| rs117864200 | 8 | 52323908 | G/A | -0.147542 | 0.030384 | 0.098388 | 0.060397 | 0.157579 | 0.057046 | -0.016650 | 0.013348 | -0.017999 | 0.027350 | 0.039021 | 0.025685 | 23.580 | No |
| rs16920507 | 9 | 4048861 | C/A | -0.147414 | 0.031270 | 0.174703 | 0.060903 | 0.075909 | 0.056731 | 0.006916 | 0.013741 | -0.031357 | 0.027044 | 0.019069 | 0.025338 | 22.224 | No |
| rs35733467 | 11 | 72271397 | G/C | -0.053806 | 0.011615 | 0.042505 | 0.022984 | 0.053777 | 0.021190 | -0.005419 | 0.005145 | -0.000027 | 0.010325 | 0.009508 | 0.009527 | 21.460 | No |

**Table S285:** Educational attainment → HDL cholesterol (8 SNPs, 0 at the stricter selection threshold)

| | | | | Exposure | | | | | | Outcome | | | | | | | |
|---|---|---|---|---|---|---|---|---|---|---|---|---|---|---|---|---|---|
| SNP | Chr | Position (bp) | EA/OA | $\hat{\gamma}_o$ | SE | $\hat{\gamma}_f$ | SE | $\hat{\gamma}_m$ | SE | $\hat{\beta}_o$ | SE | $\hat{\beta}_f$ | SE | $\hat{\beta}_m$ | SE | $F$ | Strict |
| rs1515621 | 3 | 174527965 | G/A | -0.051303 | 0.010299 | 0.073583 | 0.020637 | 0.020895 | 0.018896 | -0.003830 | 0.011844 | -0.021225 | 0.023804 | 0.026137 | 0.021723 | 24.814 | No |
| rs13109789 | 4 | 18957245 | C/G | -0.049015 | 0.009846 | 0.033181 | 0.019755 | 0.051187 | 0.018449 | -0.009048 | 0.011264 | -0.037921 | 0.022867 | 0.046689 | 0.021268 | 24.782 | No |
| rs4585328 | 4 | 115534816 | G/T | -0.048201 | 0.010272 | 0.028767 | 0.020453 | 0.062807 | 0.019041 | -0.006011 | 0.011717 | -0.031508 | 0.023590 | 0.040483 | 0.021994 | 22.019 | No |
| rs112979404 | 4 | 134332765 | A/T | 0.147903 | 0.032261 | -0.155838 | 0.062997 | -0.134160 | 0.060184 | 0.005204 | 0.036794 | -0.005677 | 0.073901 | -0.017376 | 0.070731 | 21.018 | No |
| rs149282110 | 6 | 98477430 | A/G | -0.125094 | 0.025948 | 0.079747 | 0.054004 | 0.148608 | 0.050937 | -0.040377 | 0.029709 | 0.061132 | 0.062024 | 0.019653 | 0.058063 | 23.242 | No |
| rs117864200 | 8 | 52323908 | G/A | -0.147542 | 0.030384 | 0.098388 | 0.060397 | 0.157579 | 0.057046 | -0.040807 | 0.034457 | -0.036990 | 0.070228 | 0.089948 | 0.065355 | 23.580 | No |
| rs16920507 | 9 | 4048861 | C/A | -0.147414 | 0.031270 | 0.174703 | 0.060903 | 0.075909 | 0.056731 | -0.007263 | 0.035638 | -0.040092 | 0.070976 | 0.029338 | 0.066494 | 22.224 | No |
| rs35733467 | 11 | 72271397 | G/C | -0.053806 | 0.011615 | 0.042505 | 0.022984 | 0.053777 | 0.021190 | 0.013076 | 0.013347 | -0.005041 | 0.026680 | -0.024247 | 0.024594 | 21.460 | No |

**Table S286:** Educational attainment → Height (8 SNPs, 0 at the stricter selection threshold)

| | | | | Exposure | | | | | | Outcome | | | | | | | |
|---|---|---|---|---|---|---|---|---|---|---|---|---|---|---|---|---|---|
| SNP | Chr | Position (bp) | EA/OA | $\hat{\gamma}_o$ | SE | $\hat{\gamma}_f$ | SE | $\hat{\gamma}_m$ | SE | $\hat{\beta}_o$ | SE | $\hat{\beta}_f$ | SE | $\hat{\beta}_m$ | SE | $F$ | Strict |
| rs1515621 | 3 | 174527965 | G/A | -0.051303 | 0.010299 | 0.073583 | 0.020637 | 0.020895 | 0.018896 | -0.002964 | 0.009269 | 0.000699 | 0.018411 | 0.008592 | 0.016916 | 24.814 | No |
| rs13109789 | 4 | 18957245 | C/G | -0.049015 | 0.009846 | 0.033181 | 0.019755 | 0.051187 | 0.018449 | -0.002303 | 0.008896 | -0.023710 | 0.017652 | 0.010611 | 0.016529 | 24.782 | No |
| rs4585328 | 4 | 115534816 | G/T | -0.048201 | 0.010272 | 0.028767 | 0.020453 | 0.062807 | 0.019041 | 0.002658 | 0.009304 | -0.013455 | 0.018302 | 0.010177 | 0.017061 | 22.019 | No |
| rs112979404 | 4 | 134332765 | A/T | 0.147903 | 0.032261 | -0.155838 | 0.062997 | -0.134160 | 0.060184 | 0.038188 | 0.029102 | -0.151120 | 0.056166 | 0.075586 | 0.053871 | 21.018 | No |
| rs149282110 | 6 | 98477430 | A/G | -0.125094 | 0.025948 | 0.079747 | 0.054004 | 0.148608 | 0.050937 | -0.028038 | 0.023491 | -0.041893 | 0.048355 | 0.084179 | 0.045743 | 23.242 | No |
| rs117864200 | 8 | 52323908 | G/A | -0.147542 | 0.030384 | 0.098388 | 0.060397 | 0.157579 | 0.057046 | -0.023711 | 0.027550 | 0.053147 | 0.054101 | 0.000208 | 0.051345 | 23.580 | No |
| rs16920507 | 9 | 4048861 | C/A | -0.147414 | 0.031270 | 0.174703 | 0.060903 | 0.075909 | 0.056731 | 0.010133 | 0.028270 | -0.055754 | 0.054549 | 0.046882 | 0.050843 | 22.224 | No |
| rs35733467 | 11 | 72271397 | G/C | -0.053806 | 0.011615 | 0.042505 | 0.022984 | 0.053777 | 0.021190 | -0.005747 | 0.010476 | 0.008615 | 0.020579 | 0.003748 | 0.019003 | 21.460 | No |

**Table S287:** Educational attainment → Hourly income (8 SNPs, 0 at the stricter selection threshold)

| | | | | Exposure | | | | | | Outcome | | | | | | | |
|---|---|---|---|---|---|---|---|---|---|---|---|---|---|---|---|---|---|
| SNP | Chr | Position (bp) | EA/OA | $\hat{\gamma}_o$ | SE | $\hat{\gamma}_f$ | SE | $\hat{\gamma}_m$ | SE | $\hat{\beta}_o$ | SE | $\hat{\beta}_f$ | SE | $\hat{\beta}_m$ | SE | $F$ | Strict |
| rs1515621 | 3 | 174527965 | G/A | -0.051303 | 0.010299 | 0.073583 | 0.020637 | 0.020895 | 0.018896 | -0.030102 | 0.013680 | 0.022528 | 0.025138 | 0.038459 | 0.022526 | 24.814 | No |
| rs13109789 | 4 | 18957245 | C/G | -0.049015 | 0.009846 | 0.033181 | 0.019755 | 0.051187 | 0.018449 | -0.010365 | 0.012947 | -0.025503 | 0.023941 | 0.038282 | 0.022038 | 24.782 | No |
| rs4585328 | 4 | 115534816 | G/T | -0.048201 | 0.010272 | 0.028767 | 0.020453 | 0.062807 | 0.019041 | -0.028191 | 0.013455 | 0.011700 | 0.024838 | 0.042242 | 0.022767 | 22.019 | No |
| rs112979404 | 4 | 134332765 | A/T | 0.147903 | 0.032261 | -0.155838 | 0.062997 | -0.134160 | 0.060184 | 0.070029 | 0.043100 | -0.154499 | 0.076676 | 0.002997 | 0.072043 | 21.018 | No |
| rs149282110 | 6 | 98477430 | A/G | -0.125094 | 0.025948 | 0.079747 | 0.054004 | 0.148608 | 0.050937 | -0.045589 | 0.034354 | 0.042912 | 0.065554 | 0.023981 | 0.061014 | 23.242 | No |
| rs117864200 | 8 | 52323908 | G/A | -0.147542 | 0.030384 | 0.098388 | 0.060397 | 0.157579 | 0.057046 | -0.095297 | 0.039006 | 0.067685 | 0.072911 | 0.111474 | 0.067495 | 23.580 | No |
| rs16920507 | 9 | 4048861 | C/A | -0.147414 | 0.031270 | 0.174703 | 0.060903 | 0.075909 | 0.056731 | 0.066984 | 0.041553 | -0.093635 | 0.074293 | -0.036947 | 0.069078 | 22.224 | No |
| rs35733467 | 11 | 72271397 | G/C | -0.053806 | 0.011615 | 0.042505 | 0.022984 | 0.053777 | 0.021190 | -0.002158 | 0.015319 | -0.032867 | 0.028176 | 0.028616 | 0.025488 | 21.460 | No |

**Table S288:** Educational attainment → Household income (8 SNPs, 0 at the stricter selection threshold)

| | | | | Exposure | | | | | | Outcome | | | | | | | |
|---|---|---|---|---|---|---|---|---|---|---|---|---|---|---|---|---|---|
| SNP | Chr | Position (bp) | EA/OA | $\hat{\gamma}_o$ | SE | $\hat{\gamma}_f$ | SE | $\hat{\gamma}_m$ | SE | $\hat{\beta}_o$ | SE | $\hat{\beta}_f$ | SE | $\hat{\beta}_m$ | SE | $F$ | Strict |
| rs1515621 | 3 | 174527965 | G/A | -0.051303 | 0.010299 | 0.073583 | 0.020637 | 0.020895 | 0.018896 | -0.022946 | 0.011084 | 0.027947 | 0.021914 | 0.012664 | 0.019904 | 24.814 | No |
| rs13109789 | 4 | 18957245 | C/G | -0.049015 | 0.009846 | 0.033181 | 0.019755 | 0.051187 | 0.018449 | -0.026171 | 0.010527 | 0.031914 | 0.020885 | 0.022174 | 0.019423 | 24.782 | No |
| rs4585328 | 4 | 115534816 | G/T | -0.048201 | 0.010272 | 0.028767 | 0.020453 | 0.062807 | 0.019041 | -0.028970 | 0.010949 | 0.020257 | 0.021650 | 0.038339 | 0.020000 | 22.019 | No |
| rs112979404 | 4 | 134332765 | A/T | 0.147903 | 0.032261 | -0.155838 | 0.062997 | -0.134160 | 0.060184 | 0.125316 | 0.034458 | -0.208489 | 0.066908 | -0.068538 | 0.064023 | 21.018 | No |
| rs149282110 | 6 | 98477430 | A/G | -0.125094 | 0.025948 | 0.079747 | 0.054004 | 0.148608 | 0.050937 | -0.023435 | 0.027763 | 0.011050 | 0.056274 | 0.022128 | 0.053055 | 23.242 | No |
| rs117864200 | 8 | 52323908 | G/A | -0.147542 | 0.030384 | 0.098388 | 0.060397 | 0.157579 | 0.057046 | -0.041636 | 0.032359 | -0.015592 | 0.064337 | 0.075109 | 0.060243 | 23.580 | No |
| rs16920507 | 9 | 4048861 | C/A | -0.147414 | 0.031270 | 0.174703 | 0.060903 | 0.075909 | 0.056731 | 0.005610 | 0.033291 | -0.100036 | 0.064011 | 0.063339 | 0.059061 | 22.224 | No |
| rs35733467 | 11 | 72271397 | G/C | -0.053806 | 0.011615 | 0.042505 | 0.022984 | 0.053777 | 0.021190 | -0.006460 | 0.012488 | -0.010980 | 0.024430 | 0.017425 | 0.022388 | 21.460 | No |

**Table S289:** Educational attainment $\rightarrow$ Migraine (8 SNPs, 0 at the stricter selection threshold)

| | | | | Exposure | | | | | | Outcome | | | | | | | |
|---|---|---|---|---|---|---|---|---|---|---|---|---|---|---|---|---|---|
| SNP | Chr | Position (bp) | EA/OA | $\hat{\gamma}_o$ | SE | $\hat{\gamma}_f$ | SE | $\hat{\gamma}_m$ | SE | $\hat{\beta}_o$ | SE | $\hat{\beta}_f$ | SE | $\hat{\beta}_m$ | SE | $F$ | Strict |
| rs1515621 | 3 | 174527965 | G/A | -0.051303 | 0.010299 | 0.073583 | 0.020637 | 0.020895 | 0.018896 | 0.000068 | 0.003635 | 0.001886 | 0.007240 | -0.001917 | 0.006588 | 24.814 | No |
| rs13109789 | 4 | 18957245 | C/G | -0.049015 | 0.009846 | 0.033181 | 0.019755 | 0.051187 | 0.018449 | -0.004386 | 0.003435 | -0.000569 | 0.006938 | 0.008520 | 0.006463 | 24.782 | No |
| rs4585328 | 4 | 115534816 | G/T | -0.048201 | 0.010272 | 0.028767 | 0.020453 | 0.062807 | 0.019041 | -0.007164 | 0.003572 | 0.009192 | 0.007127 | 0.001790 | 0.006617 | 22.019 | No |
| rs112979404 | 4 | 134332765 | A/T | 0.147903 | 0.032261 | -0.155838 | 0.062997 | -0.134160 | 0.060184 | -0.014903 | 0.011168 | 0.005805 | 0.022052 | 0.031747 | 0.021051 | 21.018 | No |
| rs149282110 | 6 | 98477430 | A/G | -0.125094 | 0.025948 | 0.079747 | 0.054004 | 0.148608 | 0.050937 | -0.003535 | 0.008999 | 0.017899 | 0.018864 | -0.006349 | 0.017849 | 23.242 | No |
| rs117864200 | 8 | 52323908 | G/A | -0.147542 | 0.030384 | 0.098388 | 0.060397 | 0.157579 | 0.057046 | 0.008500 | 0.010492 | 0.003640 | 0.021258 | -0.013557 | 0.020027 | 23.580 | No |
| rs16920507 | 9 | 4048861 | C/A | -0.147414 | 0.031270 | 0.174703 | 0.060903 | 0.075909 | 0.056731 | 0.000030 | 0.010869 | -0.003882 | 0.021308 | -0.005828 | 0.019857 | 22.224 | No |
| rs35733467 | 11 | 72271397 | G/C | -0.053806 | 0.011615 | 0.042505 | 0.022984 | 0.053777 | 0.021190 | -0.005859 | 0.004072 | 0.013364 | 0.008044 | -0.000399 | 0.007389 | 21.460 | No |

**Table S290:** Educational attainment $\rightarrow$ Morningness (8 SNPs, 0 at the stricter selection threshold)

| | | | | Exposure | | | | | | Outcome | | | | | | | |
|---|---|---|---|---|---|---|---|---|---|---|---|---|---|---|---|---|---|
| SNP | Chr | Position (bp) | EA/OA | $\hat{\gamma}_o$ | SE | $\hat{\gamma}_f$ | SE | $\hat{\gamma}_m$ | SE | $\hat{\beta}_o$ | SE | $\hat{\beta}_f$ | SE | $\hat{\beta}_m$ | SE | $F$ | Strict |
| rs1515621 | 3 | 174527965 | G/A | -0.051303 | 0.010299 | 0.073583 | 0.020637 | 0.020895 | 0.018896 | -0.006251 | 0.011408 | 0.013487 | 0.022841 | -0.010662 | 0.020791 | 24.814 | No |
| rs13109789 | 4 | 18957245 | C/G | -0.049015 | 0.009846 | 0.033181 | 0.019755 | 0.051187 | 0.018449 | 0.011037 | 0.010789 | -0.022390 | 0.021774 | 0.001697 | 0.020279 | 24.782 | No |
| rs4585328 | 4 | 115534816 | G/T | -0.048201 | 0.010272 | 0.028767 | 0.020453 | 0.062807 | 0.019041 | 0.008645 | 0.011241 | 0.004194 | 0.022548 | -0.021288 | 0.020929 | 22.019 | No |
| rs112979404 | 4 | 134332765 | A/T | 0.147903 | 0.032261 | -0.155838 | 0.062997 | -0.134160 | 0.060184 | 0.031488 | 0.035178 | -0.085084 | 0.069265 | 0.022201 | 0.066086 | 21.018 | No |
| rs149282110 | 6 | 98477430 | A/G | -0.125094 | 0.025948 | 0.079747 | 0.054004 | 0.148608 | 0.050937 | -0.032700 | 0.028472 | 0.039538 | 0.059320 | -0.004185 | 0.055888 | 23.242 | No |
| rs117864200 | 8 | 52323908 | G/A | -0.147542 | 0.030384 | 0.098388 | 0.060397 | 0.157579 | 0.057046 | 0.018166 | 0.033290 | -0.063389 | 0.066997 | 0.037743 | 0.063018 | 23.580 | No |
| rs16920507 | 9 | 4048861 | C/A | -0.147414 | 0.031270 | 0.174703 | 0.060903 | 0.075909 | 0.056731 | 0.029389 | 0.034191 | -0.151148 | 0.067163 | 0.099136 | 0.062253 | 22.224 | No |
| rs35733467 | 11 | 72271397 | G/C | -0.053806 | 0.011615 | 0.042505 | 0.022984 | 0.053777 | 0.021190 | 0.013739 | 0.012825 | -0.005587 | 0.025400 | -0.009309 | 0.023327 | 21.460 | No |

**Table S291:** Educational attainment $\rightarrow$ Myopia (8 SNPs, 0 at the stricter selection threshold)

| | | | | Exposure | | | | | | Outcome | | | | | | | |
|---|---|---|---|---|---|---|---|---|---|---|---|---|---|---|---|---|---|
| SNP | Chr | Position (bp) | EA/OA | $\hat{\gamma}_o$ | SE | $\hat{\gamma}_f$ | SE | $\hat{\gamma}_m$ | SE | $\hat{\beta}_o$ | SE | $\hat{\beta}_f$ | SE | $\hat{\beta}_m$ | SE | $F$ | Strict |
| rs1515621 | 3 | 174527965 | G/A | -0.051303 | 0.010299 | 0.073583 | 0.020637 | 0.020895 | 0.018896 | 0.008765 | 0.008459 | 0.013248 | 0.014894 | -0.024424 | 0.013332 | 24.814 | No |
| rs13109789 | 4 | 18957245 | C/G | -0.049015 | 0.009846 | 0.033181 | 0.019755 | 0.051187 | 0.018449 | -0.007728 | 0.008039 | 0.002541 | 0.014388 | 0.008075 | 0.013172 | 24.782 | No |
| rs4585328 | 4 | 115534816 | G/T | -0.048201 | 0.010272 | 0.028767 | 0.020453 | 0.062807 | 0.019041 | -0.006400 | 0.008390 | 0.005969 | 0.014782 | 0.007222 | 0.013582 | 22.019 | No |
| rs112979404 | 4 | 134332765 | A/T | 0.147903 | 0.032261 | -0.155838 | 0.062997 | -0.134160 | 0.060184 | 0.005480 | 0.026073 | -0.017403 | 0.044007 | -0.002258 | 0.043008 | 21.018 | No |
| rs149282110 | 6 | 98477430 | A/G | -0.125094 | 0.025948 | 0.079747 | 0.054004 | 0.148608 | 0.050937 | 0.052524 | 0.020933 | -0.093220 | 0.037581 | -0.018965 | 0.035492 | 23.242 | No |
| rs117864200 | 8 | 52323908 | G/A | -0.147542 | 0.030384 | 0.098388 | 0.060397 | 0.157579 | 0.057046 | -0.017339 | 0.024594 | 0.072879 | 0.043844 | -0.058987 | 0.039500 | 23.580 | No |
| rs16920507 | 9 | 4048861 | C/A | -0.147414 | 0.031270 | 0.174703 | 0.060903 | 0.075909 | 0.056731 | 0.054023 | 0.025225 | -0.039277 | 0.042722 | -0.058281 | 0.039304 | 22.224 | No |
| rs35733467 | 11 | 72271397 | G/C | -0.053806 | 0.011615 | 0.042505 | 0.022984 | 0.053777 | 0.021190 | -0.006377 | 0.009437 | 0.026052 | 0.016609 | -0.011553 | 0.014843 | 21.460 | No |

**Table S292:** Educational attainment → Neuroticism (8 SNPs, 0 at the stricter selection threshold)

| | | | | Exposure | | | | | | Outcome | | | | | | | |
|---|---|---|---|---|---|---|---|---|---|---|---|---|---|---|---|---|---|
| SNP | Chr | Position (bp) | EA/OA | $\hat{\gamma}_o$ | SE | $\hat{\gamma}_f$ | SE | $\hat{\gamma}_m$ | SE | $\hat{\beta}_o$ | SE | $\hat{\beta}_f$ | SE | $\hat{\beta}_m$ | SE | $F$ | Strict |
| rs1515621 | 3 | 174527965 | G/A | -0.051303 | 0.010299 | 0.073583 | 0.020637 | 0.020895 | 0.018896 | -0.015185 | 0.012563 | 0.000075 | 0.024861 | 0.029280 | 0.022661 | 24.814 | No |
| rs13109789 | 4 | 18957245 | C/G | -0.049015 | 0.009846 | 0.033181 | 0.019755 | 0.051187 | 0.018449 | 0.032622 | 0.011896 | -0.004040 | 0.023736 | -0.053186 | 0.022104 | 24.782 | No |
| rs4585328 | 4 | 115534816 | G/T | -0.048201 | 0.010272 | 0.028767 | 0.020453 | 0.062807 | 0.019041 | 0.025864 | 0.012388 | -0.023554 | 0.024559 | -0.033353 | 0.022671 | 22.019 | No |
| rs112979404 | 4 | 134332765 | A/T | 0.147903 | 0.032261 | -0.155838 | 0.062997 | -0.134160 | 0.060184 | -0.050259 | 0.038368 | 0.035545 | 0.075336 | 0.044689 | 0.072728 | 21.018 | No |
| rs149282110 | 6 | 98477430 | A/G | -0.125094 | 0.025948 | 0.079747 | 0.054004 | 0.148608 | 0.050937 | 0.001041 | 0.031366 | 0.014971 | 0.063876 | 0.028377 | 0.060653 | 23.242 | No |
| rs117864200 | 8 | 52323908 | G/A | -0.147542 | 0.030384 | 0.098388 | 0.060397 | 0.157579 | 0.057046 | 0.048092 | 0.036469 | 0.085497 | 0.073012 | -0.137667 | 0.068318 | 23.580 | No |
| rs16920507 | 9 | 4048861 | C/A | -0.147414 | 0.031270 | 0.174703 | 0.060903 | 0.075909 | 0.056731 | -0.032282 | 0.037779 | 0.045094 | 0.073104 | 0.029725 | 0.067510 | 22.224 | No |
| rs35733467 | 11 | 72271397 | G/C | -0.053806 | 0.011615 | 0.042505 | 0.022984 | 0.053777 | 0.021190 | -0.012394 | 0.014176 | 0.010403 | 0.027892 | -0.001188 | 0.025532 | 21.460 | No |

**Table S293:** Educational attainment → Non-HDL cholesterol (8 SNPs, 0 at the stricter selection threshold)

| | | | | Exposure | | | | | | Outcome | | | | | | | |
|---|---|---|---|---|---|---|---|---|---|---|---|---|---|---|---|---|---|
| SNP | Chr | Position (bp) | EA/OA | $\hat{\gamma}_o$ | SE | $\hat{\gamma}_f$ | SE | $\hat{\gamma}_m$ | SE | $\hat{\beta}_o$ | SE | $\hat{\beta}_f$ | SE | $\hat{\beta}_m$ | SE | $F$ | Strict |
| rs1515621 | 3 | 174527965 | G/A | -0.051303 | 0.010299 | 0.073583 | 0.020637 | 0.020895 | 0.018896 | 0.008008 | 0.011476 | 0.008308 | 0.023111 | -0.011035 | 0.021085 | 24.814 | No |
| rs13109789 | 4 | 18957245 | C/G | -0.049015 | 0.009846 | 0.033181 | 0.019755 | 0.051187 | 0.018449 | -0.020400 | 0.010894 | 0.005173 | 0.022087 | 0.028944 | 0.020602 | 24.782 | No |
| rs4585328 | 4 | 115534816 | G/T | -0.048201 | 0.010272 | 0.028767 | 0.020453 | 0.062807 | 0.019041 | -0.004445 | 0.011351 | 0.012609 | 0.022902 | -0.005826 | 0.021288 | 22.019 | No |
| rs112979404 | 4 | 134332765 | A/T | 0.147903 | 0.032261 | -0.155838 | 0.062997 | -0.134160 | 0.060184 | 0.059921 | 0.035571 | -0.038968 | 0.070126 | -0.067231 | 0.067307 | 21.018 | No |
| rs149282110 | 6 | 98477430 | A/G | -0.125094 | 0.025948 | 0.079747 | 0.054004 | 0.148608 | 0.050937 | 0.013857 | 0.028794 | -0.057299 | 0.060331 | 0.042561 | 0.056665 | 23.242 | No |
| rs117864200 | 8 | 52323908 | G/A | -0.147542 | 0.030384 | 0.098388 | 0.060397 | 0.157579 | 0.057046 | -0.022318 | 0.033543 | 0.117609 | 0.067867 | -0.078080 | 0.063403 | 23.580 | No |
| rs16920507 | 9 | 4048861 | C/A | -0.147414 | 0.031270 | 0.174703 | 0.060903 | 0.075909 | 0.056731 | -0.021616 | 0.034756 | 0.037610 | 0.068983 | 0.006437 | 0.063621 | 22.224 | No |
| rs35733467 | 11 | 72271397 | G/C | -0.053806 | 0.011615 | 0.042505 | 0.022984 | 0.053777 | 0.021190 | -0.000802 | 0.012932 | -0.017155 | 0.025819 | 0.025742 | 0.023786 | 21.460 | No |

**Table S294:** Educational attainment → Number of children (8 SNPs, 0 at the stricter selection threshold)

| | | | | Exposure | | | | | | Outcome | | | | | | | |
|---|---|---|---|---|---|---|---|---|---|---|---|---|---|---|---|---|---|
| SNP | Chr | Position (bp) | EA/OA | $\hat{\gamma}_o$ | SE | $\hat{\gamma}_f$ | SE | $\hat{\gamma}_m$ | SE | $\hat{\beta}_o$ | SE | $\hat{\beta}_f$ | SE | $\hat{\beta}_m$ | SE | $F$ | Strict |
| rs1515621 | 3 | 174527965 | G/A | -0.051303 | 0.010299 | 0.073583 | 0.020637 | 0.020895 | 0.018896 | -0.017602 | 0.011289 | 0.014196 | 0.022646 | 0.018126 | 0.020619 | 24.814 | No |
| rs13109789 | 4 | 18957245 | C/G | -0.049015 | 0.009846 | 0.033181 | 0.019755 | 0.051187 | 0.018449 | 0.001624 | 0.010682 | 0.017977 | 0.021578 | -0.015078 | 0.020101 | 24.782 | No |
| rs4585328 | 4 | 115534816 | G/T | -0.048201 | 0.010272 | 0.028767 | 0.020453 | 0.062807 | 0.019041 | 0.013364 | 0.011131 | -0.004228 | 0.022349 | -0.026377 | 0.020747 | 22.019 | No |
| rs112979404 | 4 | 134332765 | A/T | 0.147903 | 0.032261 | -0.155838 | 0.062997 | -0.134160 | 0.060184 | 0.004026 | 0.034799 | -0.010712 | 0.068594 | -0.005507 | 0.065447 | 21.018 | No |
| rs149282110 | 6 | 98477430 | A/G | -0.125094 | 0.025948 | 0.079747 | 0.054004 | 0.148608 | 0.050937 | 0.012987 | 0.028211 | 0.045260 | 0.058794 | -0.052228 | 0.055449 | 23.242 | No |
| rs117864200 | 8 | 52323908 | G/A | -0.147542 | 0.030384 | 0.098388 | 0.060397 | 0.157579 | 0.057046 | -0.052612 | 0.032968 | 0.023622 | 0.066536 | 0.113382 | 0.062576 | 23.580 | No |
| rs16920507 | 9 | 4048861 | C/A | -0.147414 | 0.031270 | 0.174703 | 0.060903 | 0.075909 | 0.056731 | 0.006300 | 0.033891 | -0.007220 | 0.066629 | -0.020453 | 0.061743 | 22.224 | No |
| rs35733467 | 11 | 72271397 | G/C | -0.053806 | 0.011615 | 0.042505 | 0.022984 | 0.053777 | 0.021190 | -0.008516 | 0.012697 | 0.012974 | 0.025172 | 0.014464 | 0.023114 | 21.460 | No |

**Table S295:** Educational attainment → Self-rated health (8 SNPs, 0 at the stricter selection threshold)

| | | | | Exposure | | | | | | Outcome | | | | | | | |
|---|---|---|---|---|---|---|---|---|---|---|---|---|---|---|---|---|---|
| SNP | Chr | Position (bp) | EA/OA | $\hat{\gamma}_o$ | SE | $\hat{\gamma}_f$ | SE | $\hat{\gamma}_m$ | SE | $\hat{\beta}_o$ | SE | $\hat{\beta}_f$ | SE | $\hat{\beta}_m$ | SE | $F$ | Strict |
| rs1515621 | 3 | 174527965 | G/A | -0.051303 | 0.010299 | 0.073583 | 0.020637 | 0.020895 | 0.018896 | -0.004407 | 0.011329 | -0.011333 | 0.022693 | 0.013866 | 0.020673 | 24.814 | No |
| rs13109789 | 4 | 18957245 | C/G | -0.049015 | 0.009846 | 0.033181 | 0.019755 | 0.051187 | 0.018449 | -0.011441 | 0.010732 | -0.012437 | 0.021633 | 0.021781 | 0.020156 | 24.782 | No |
| rs4585328 | 4 | 115534816 | G/T | -0.048201 | 0.010272 | 0.028767 | 0.020453 | 0.062807 | 0.019041 | 0.013085 | 0.011188 | 0.010268 | 0.022429 | -0.025370 | 0.020826 | 22.019 | No |
| rs112979404 | 4 | 134332765 | A/T | 0.147903 | 0.032261 | -0.155838 | 0.062997 | -0.134160 | 0.060184 | 0.019397 | 0.035008 | 0.105791 | 0.068965 | -0.168364 | 0.065809 | 21.018 | No |
| rs149282110 | 6 | 98477430 | A/G | -0.125094 | 0.025948 | 0.079747 | 0.054004 | 0.148608 | 0.050937 | -0.031105 | 0.028374 | -0.016627 | 0.059008 | 0.060500 | 0.055516 | 23.242 | No |
| rs117864200 | 8 | 52323908 | G/A | -0.147542 | 0.030384 | 0.098388 | 0.060397 | 0.157579 | 0.057046 | -0.030817 | 0.033190 | -0.041542 | 0.066594 | 0.062805 | 0.062729 | 23.580 | No |
| rs16920507 | 9 | 4048861 | C/A | -0.147414 | 0.031270 | 0.174703 | 0.060903 | 0.075909 | 0.056731 | 0.042649 | 0.034001 | -0.086925 | 0.066720 | -0.007340 | 0.061839 | 22.224 | No |
| rs35733467 | 11 | 72271397 | G/C | -0.053806 | 0.011615 | 0.042505 | 0.022984 | 0.053777 | 0.021190 | 0.000383 | 0.012748 | 0.005692 | 0.025255 | -0.005570 | 0.023204 | 21.460 | No |

**Table S296:** Educational attainment → Subjective well-being (8 SNPs, 0 at the stricter selection threshold)

| | | | | Exposure | | | | | | Outcome | | | | | | | |
|---|---|---|---|---|---|---|---|---|---|---|---|---|---|---|---|---|---|
| SNP | Chr | Position (bp) | EA/OA | $\hat{\gamma}_o$ | SE | $\hat{\gamma}_f$ | SE | $\hat{\gamma}_m$ | SE | $\hat{\beta}_o$ | SE | $\hat{\beta}_f$ | SE | $\hat{\beta}_m$ | SE | $F$ | Strict |
| rs1515621 | 3 | 174527965 | G/A | -0.051303 | 0.010299 | 0.073583 | 0.020637 | 0.020895 | 0.018896 | 0.029281 | 0.018215 | -0.016082 | 0.035640 | -0.051976 | 0.033072 | 24.814 | No |
| rs13109789 | 4 | 18957245 | C/G | -0.049015 | 0.009846 | 0.033181 | 0.019755 | 0.051187 | 0.018449 | -0.042613 | 0.017296 | 0.050448 | 0.034650 | 0.037923 | 0.032365 | 24.782 | No |
| rs4585328 | 4 | 115534816 | G/T | -0.048201 | 0.010272 | 0.028767 | 0.020453 | 0.062807 | 0.019041 | 0.021480 | 0.018234 | -0.030467 | 0.035859 | -0.002674 | 0.033599 | 22.019 | No |
| rs112979404 | 4 | 134332765 | A/T | 0.147903 | 0.032261 | -0.155838 | 0.062997 | -0.134160 | 0.060184 | -0.021976 | 0.058868 | 0.126574 | 0.109233 | -0.070093 | 0.107871 | 21.018 | No |
| rs149282110 | 6 | 98477430 | A/G | -0.125094 | 0.025948 | 0.079747 | 0.054004 | 0.148608 | 0.050937 | 0.018573 | 0.047014 | 0.054881 | 0.091471 | -0.065226 | 0.090877 | 23.242 | No |
| rs117864200 | 8 | 52323908 | G/A | -0.147542 | 0.030384 | 0.098388 | 0.060397 | 0.157579 | 0.057046 | -0.101822 | 0.052692 | 0.317013 | 0.105792 | -0.167180 | 0.100540 | 23.580 | No |
| rs16920507 | 9 | 4048861 | C/A | -0.147414 | 0.031270 | 0.174703 | 0.060903 | 0.075909 | 0.056731 | 0.161316 | 0.054431 | -0.123316 | 0.105221 | -0.185050 | 0.096559 | 22.224 | No |
| rs35733467 | 11 | 72271397 | G/C | -0.053806 | 0.011615 | 0.042505 | 0.022984 | 0.053777 | 0.021190 | 0.031275 | 0.020347 | -0.020453 | 0.040055 | -0.022380 | 0.037059 | 21.460 | No |

**Table S297:** Educational attainment → Systolic blood pressure (8 SNPs, 0 at the stricter selection threshold)

| | | | | Exposure | | | | | | Outcome | | | | | | | |
|---|---|---|---|---|---|---|---|---|---|---|---|---|---|---|---|---|---|
| SNP | Chr | Position (bp) | EA/OA | $\hat{\gamma}_o$ | SE | $\hat{\gamma}_f$ | SE | $\hat{\gamma}_m$ | SE | $\hat{\beta}_o$ | SE | $\hat{\beta}_f$ | SE | $\hat{\beta}_m$ | SE | $F$ | Strict |
| rs1515621 | 3 | 174527965 | G/A | -0.051303 | 0.010299 | 0.073583 | 0.020637 | 0.020895 | 0.018896 | 0.006107 | 0.011298 | -0.003395 | 0.022805 | -0.015738 | 0.020797 | 24.814 | No |
| rs13109789 | 4 | 18957245 | C/G | -0.049015 | 0.009846 | 0.033181 | 0.019755 | 0.051187 | 0.018449 | -0.001874 | 0.010720 | 0.026903 | 0.021773 | -0.029509 | 0.020300 | 24.782 | No |
| rs4585328 | 4 | 115534816 | G/T | -0.048201 | 0.010272 | 0.028767 | 0.020453 | 0.062807 | 0.019041 | 0.005426 | 0.011176 | -0.015971 | 0.022537 | -0.003057 | 0.020950 | 22.019 | No |
| rs112979404 | 4 | 134332765 | A/T | 0.147903 | 0.032261 | -0.155838 | 0.062997 | -0.134160 | 0.060184 | -0.006243 | 0.035112 | -0.028090 | 0.069138 | 0.059968 | 0.065938 | 21.018 | No |
| rs149282110 | 6 | 98477430 | A/G | -0.125094 | 0.025948 | 0.079747 | 0.054004 | 0.148608 | 0.050937 | 0.047966 | 0.028236 | -0.070742 | 0.059441 | -0.001872 | 0.056040 | 23.242 | No |
| rs117864200 | 8 | 52323908 | G/A | -0.147542 | 0.030384 | 0.098388 | 0.060397 | 0.157579 | 0.057046 | -0.002598 | 0.032998 | 0.017053 | 0.066593 | -0.033357 | 0.062854 | 23.580 | No |
| rs16920507 | 9 | 4048861 | C/A | -0.147414 | 0.031270 | 0.174703 | 0.060903 | 0.075909 | 0.056731 | 0.008601 | 0.034082 | -0.125051 | 0.067126 | 0.090543 | 0.062458 | 22.224 | No |
| rs35733467 | 11 | 72271397 | G/C | -0.053806 | 0.011615 | 0.042505 | 0.022984 | 0.053777 | 0.021190 | -0.000820 | 0.012701 | 0.007953 | 0.025356 | -0.016397 | 0.023323 | 21.460 | No |

### Ever smoked

**Table S298:** Ever smoked → Age at first birth (5 SNPs, 0 at the stricter selection threshold)

| | | | | Exposure | | | | | | Outcome | | | | | | | |
|---|---|---|---|---|---|---|---|---|---|---|---|---|---|---|---|---|---|
| SNP | Chr | Position (bp) | EA/OA | $\hat{\gamma}_o$ | SE | $\hat{\gamma}_f$ | SE | $\hat{\gamma}_m$ | SE | $\hat{\beta}_o$ | SE | $\hat{\beta}_f$ | SE | $\hat{\beta}_m$ | SE | $F$ | Strict |
| rs78252530 | 1 | 115219844 | A/G | -0.042866 | 0.009030 | 0.045125 | 0.018141 | 0.035761 | 0.017059 | -0.001119 | 0.028619 | -0.039527 | 0.058886 | 0.042621 | 0.055387 | 22.535 | No |
| rs6436253 | 2 | 222210670 | G/A | -0.023256 | 0.004878 | 0.022945 | 0.009873 | 0.019792 | 0.009239 | 0.005685 | 0.015366 | 0.039860 | 0.032257 | -0.053220 | 0.030025 | 22.729 | No |
| rs10835498 | 11 | 29258947 | A/G | 0.024376 | 0.005218 | -0.034537 | 0.010431 | -0.012309 | 0.009534 | 0.019575 | 0.016282 | -0.009914 | 0.033890 | -0.047556 | 0.031104 | 21.823 | No |
| rs2348966 | 13 | 90197967 | A/G | -0.051203 | 0.010904 | 0.022894 | 0.022798 | 0.070222 | 0.020859 | 0.025076 | 0.033704 | -0.147489 | 0.071830 | 0.115109 | 0.065212 | 22.051 | No |
| rs6015515 | 20 | 58087626 | T/C | 0.030158 | 0.006396 | -0.022963 | 0.012904 | -0.033864 | 0.011966 | -0.021653 | 0.020342 | -0.016113 | 0.042654 | 0.045231 | 0.039393 | 22.232 | No |

**Table S299:** Ever smoked → Age at menarche (5 SNPs, 0 at the stricter selection threshold)

| | | | | Exposure | | | | | | Outcome | | | | | | | |
|---|---|---|---|---|---|---|---|---|---|---|---|---|---|---|---|---|---|
| SNP | Chr | Position (bp) | EA/OA | $\hat{\gamma}_o$ | SE | $\hat{\gamma}_f$ | SE | $\hat{\gamma}_m$ | SE | $\hat{\beta}_o$ | SE | $\hat{\beta}_f$ | SE | $\hat{\beta}_m$ | SE | $F$ | Strict |
| rs78252530 | 1 | 115219844 | A/G | -0.042866 | 0.009030 | 0.045125 | 0.018141 | 0.035761 | 0.017059 | -0.002558 | 0.024247 | 0.004377 | 0.047926 | 0.004036 | 0.044540 | 22.535 | No |
| rs6436253 | 2 | 222210670 | G/A | -0.023256 | 0.004878 | 0.022945 | 0.009873 | 0.019792 | 0.009239 | 0.011197 | 0.013149 | -0.040470 | 0.026213 | 0.026456 | 0.024323 | 22.729 | No |
| rs10835498 | 11 | 29258947 | A/G | 0.024376 | 0.005218 | -0.034537 | 0.010431 | -0.012309 | 0.009534 | 0.013270 | 0.014062 | -0.072513 | 0.027710 | 0.036635 | 0.025136 | 21.823 | No |
| rs2348966 | 13 | 90197967 | A/G | -0.051203 | 0.010904 | 0.022894 | 0.022798 | 0.070222 | 0.020859 | -0.003372 | 0.029043 | -0.072701 | 0.058725 | 0.071783 | 0.053278 | 22.051 | No |
| rs6015515 | 20 | 58087626 | T/C | 0.030158 | 0.006396 | -0.022963 | 0.012904 | -0.033864 | 0.011966 | -0.003016 | 0.017372 | -0.014910 | 0.034644 | 0.017767 | 0.031783 | 22.232 | No |

**Table S300:** Ever smoked → Asthma (5 SNPs, 0 at the stricter selection threshold)

| | | | | Exposure | | | | | | Outcome | | | | | | | |
|---|---|---|---|---|---|---|---|---|---|---|---|---|---|---|---|---|---|
| SNP | Chr | Position (bp) | EA/OA | $\hat{\gamma}_o$ | SE | $\hat{\gamma}_f$ | SE | $\hat{\gamma}_m$ | SE | $\hat{\beta}_o$ | SE | $\hat{\beta}_f$ | SE | $\hat{\beta}_m$ | SE | $F$ | Strict |
| rs78252530 | 1 | 115219844 | A/G | -0.042866 | 0.009030 | 0.045125 | 0.018141 | 0.035761 | 0.017059 | -0.006029 | 0.006847 | 0.001658 | 0.013579 | 0.010056 | 0.012765 | 22.535 | No |
| rs6436253 | 2 | 222210670 | G/A | -0.023256 | 0.004878 | 0.022945 | 0.009873 | 0.019792 | 0.009239 | 0.002411 | 0.003697 | 0.001494 | 0.007405 | -0.006380 | 0.006923 | 22.729 | No |
| rs10835498 | 11 | 29258947 | A/G | 0.024376 | 0.005218 | -0.034537 | 0.010431 | -0.012309 | 0.009534 | 0.002194 | 0.003972 | 0.005568 | 0.007833 | -0.009085 | 0.007151 | 21.823 | No |
| rs2348966 | 13 | 90197967 | A/G | -0.051203 | 0.010904 | 0.022894 | 0.022798 | 0.070222 | 0.020859 | 0.009708 | 0.008261 | -0.014928 | 0.017143 | -0.002946 | 0.015665 | 22.051 | No |
| rs6015515 | 20 | 58087626 | T/C | 0.030158 | 0.006396 | -0.022963 | 0.012904 | -0.033864 | 0.011966 | -0.004258 | 0.004848 | -0.001282 | 0.009675 | 0.006617 | 0.008971 | 22.232 | No |

**Table S301:** Ever smoked → BMI (5 SNPs, 0 at the stricter selection threshold)

| | | | | Exposure | | | | | | Outcome | | | | | | | |
|---|---|---|---|---|---|---|---|---|---|---|---|---|---|---|---|---|---|
| SNP | Chr | Position (bp) | EA/OA | $\hat{\gamma}_o$ | SE | $\hat{\gamma}_f$ | SE | $\hat{\gamma}_m$ | SE | $\hat{\beta}_o$ | SE | $\hat{\beta}_f$ | SE | $\hat{\beta}_m$ | SE | $F$ | Strict |
| rs78252530 | 1 | 115219844 | A/G | -0.042866 | 0.009030 | 0.045125 | 0.018141 | 0.035761 | 0.017059 | -0.002213 | 0.017759 | 0.042942 | 0.035502 | -0.062101 | 0.033443 | 22.535 | No |
| rs6436253 | 2 | 222210670 | G/A | -0.023256 | 0.004878 | 0.022945 | 0.009873 | 0.019792 | 0.009239 | -0.012577 | 0.009607 | 0.000053 | 0.019371 | 0.033371 | 0.018152 | 22.729 | No |
| rs10835498 | 11 | 29258947 | A/G | 0.024376 | 0.005218 | -0.034537 | 0.010431 | -0.012309 | 0.009534 | -0.001112 | 0.010224 | 0.006871 | 0.020421 | 0.018942 | 0.018692 | 21.823 | No |
| rs2348966 | 13 | 90197967 | A/G | -0.051203 | 0.010904 | 0.022894 | 0.022798 | 0.070222 | 0.020859 | 0.019134 | 0.021498 | 0.059515 | 0.044738 | -0.092917 | 0.040915 | 22.051 | No |
| rs6015515 | 20 | 58087626 | T/C | 0.030158 | 0.006396 | -0.022963 | 0.012904 | -0.033864 | 0.011966 | -0.010196 | 0.012594 | 0.045444 | 0.025324 | -0.021618 | 0.023515 | 22.232 | No |

**Table S302:** Ever smoked $\rightarrow$ Cigarettes per day (5 SNPs, 0 at the stricter selection threshold)

| | | | | Exposure | | | | | | Outcome | | | | | | | |
|---|---|---|---|---|---|---|---|---|---|---|---|---|---|---|---|---|---|
| SNP | Chr | Position (bp) | EA/OA | $\hat{\gamma}_o$ | SE | $\hat{\gamma}_f$ | SE | $\hat{\gamma}_m$ | SE | $\hat{\beta}_o$ | SE | $\hat{\beta}_f$ | SE | $\hat{\beta}_m$ | SE | $F$ | Strict |
| rs78252530 | 1 | 115219844 | A/G | -0.042866 | 0.009030 | 0.045125 | 0.018141 | 0.035761 | 0.017059 | 0.008994 | 0.032064 | -0.007573 | 0.066902 | -0.006956 | 0.062722 | 22.535 | No |
| rs6436253 | 2 | 222210670 | G/A | -0.023256 | 0.004878 | 0.022945 | 0.009873 | 0.019792 | 0.009239 | -0.004616 | 0.017790 | -0.003793 | 0.038563 | 0.017072 | 0.035967 | 22.729 | No |
| rs10835498 | 11 | 29258947 | A/G | 0.024376 | 0.005218 | -0.034537 | 0.010431 | -0.012309 | 0.009534 | -0.028023 | 0.019405 | 0.013571 | 0.040540 | 0.038235 | 0.036712 | 21.823 | No |
| rs2348966 | 13 | 90197967 | A/G | -0.051203 | 0.010904 | 0.022894 | 0.022798 | 0.070222 | 0.020859 | 0.048554 | 0.037520 | 0.069025 | 0.087100 | -0.168073 | 0.080253 | 22.051 | No |
| rs6015515 | 20 | 58087626 | T/C | 0.030158 | 0.006396 | -0.022963 | 0.012904 | -0.033864 | 0.011966 | 0.015495 | 0.023651 | -0.022361 | 0.052743 | -0.010927 | 0.048550 | 22.232 | No |

**Table S303:** Ever smoked $\rightarrow$ Cognitive performance (5 SNPs, 0 at the stricter selection threshold)

| | | | | Exposure | | | | | | Outcome | | | | | | | |
|---|---|---|---|---|---|---|---|---|---|---|---|---|---|---|---|---|---|
| SNP | Chr | Position (bp) | EA/OA | $\hat{\gamma}_o$ | SE | $\hat{\gamma}_f$ | SE | $\hat{\gamma}_m$ | SE | $\hat{\beta}_o$ | SE | $\hat{\beta}_f$ | SE | $\hat{\beta}_m$ | SE | $F$ | Strict |
| rs78252530 | 1 | 115219844 | A/G | -0.042866 | 0.009030 | 0.045125 | 0.018141 | 0.035761 | 0.017059 | -0.033727 | 0.028639 | 0.034178 | 0.055136 | 0.030255 | 0.052640 | 22.535 | No |
| rs6436253 | 2 | 222210670 | G/A | -0.023256 | 0.004878 | 0.022945 | 0.009873 | 0.019792 | 0.009239 | 0.002358 | 0.015482 | -0.050433 | 0.030942 | 0.041918 | 0.029332 | 22.729 | No |
| rs10835498 | 11 | 29258947 | A/G | 0.024376 | 0.005218 | -0.034537 | 0.010431 | -0.012309 | 0.009534 | -0.010755 | 0.016594 | -0.002904 | 0.032467 | 0.019714 | 0.030120 | 21.823 | No |
| rs2348966 | 13 | 90197967 | A/G | -0.051203 | 0.010904 | 0.022894 | 0.022798 | 0.070222 | 0.020859 | -0.028597 | 0.034761 | 0.031270 | 0.071093 | 0.025342 | 0.064902 | 22.051 | No |
| rs6015515 | 20 | 58087626 | T/C | 0.030158 | 0.006396 | -0.022963 | 0.012904 | -0.033864 | 0.011966 | 0.040975 | 0.020450 | -0.032677 | 0.040308 | -0.038173 | 0.037867 | 22.232 | No |

**Table S304:** Ever smoked $\rightarrow$ Depressive symptoms (5 SNPs, 0 at the stricter selection threshold)

| | | | | Exposure | | | | | | Outcome | | | | | | | |
|---|---|---|---|---|---|---|---|---|---|---|---|---|---|---|---|---|---|
| SNP | Chr | Position (bp) | EA/OA | $\hat{\gamma}_o$ | SE | $\hat{\gamma}_f$ | SE | $\hat{\gamma}_m$ | SE | $\hat{\beta}_o$ | SE | $\hat{\beta}_f$ | SE | $\hat{\beta}_m$ | SE | $F$ | Strict |
| rs78252530 | 1 | 115219844 | A/G | -0.042866 | 0.009030 | 0.045125 | 0.018141 | 0.035761 | 0.017059 | -0.002947 | 0.019071 | -0.031719 | 0.037822 | 0.042483 | 0.035506 | 22.535 | No |
| rs6436253 | 2 | 222210670 | G/A | -0.023256 | 0.004878 | 0.022945 | 0.009873 | 0.019792 | 0.009239 | 0.013863 | 0.010274 | -0.021349 | 0.020536 | -0.002055 | 0.019237 | 22.729 | No |
| rs10835498 | 11 | 29258947 | A/G | 0.024376 | 0.005218 | -0.034537 | 0.010431 | -0.012309 | 0.009534 | -0.023336 | 0.011041 | 0.026713 | 0.021772 | 0.028021 | 0.019853 | 21.823 | No |
| rs2348966 | 13 | 90197967 | A/G | -0.051203 | 0.010904 | 0.022894 | 0.022798 | 0.070222 | 0.020859 | 0.021167 | 0.023038 | -0.016306 | 0.047406 | -0.030331 | 0.043298 | 22.051 | No |
| rs6015515 | 20 | 58087626 | T/C | 0.030158 | 0.006396 | -0.022963 | 0.012904 | -0.033864 | 0.011966 | -0.018431 | 0.013480 | 0.025284 | 0.026952 | 0.004023 | 0.024990 | 22.232 | No |

**Table S305:** Ever smoked $\rightarrow$ Diastolic blood pressure (5 SNPs, 0 at the stricter selection threshold)

| | | | | Exposure | | | | | | Outcome | | | | | | | |
|---|---|---|---|---|---|---|---|---|---|---|---|---|---|---|---|---|---|
| SNP | Chr | Position (bp) | EA/OA | $\hat{\gamma}_o$ | SE | $\hat{\gamma}_f$ | SE | $\hat{\gamma}_m$ | SE | $\hat{\beta}_o$ | SE | $\hat{\beta}_f$ | SE | $\hat{\beta}_m$ | SE | $F$ | Strict |
| rs78252530 | 1 | 115219844 | A/G | -0.042866 | 0.009030 | 0.045125 | 0.018141 | 0.035761 | 0.017059 | -0.001685 | 0.018351 | 0.020868 | 0.036781 | -0.034141 | 0.034626 | 22.535 | No |
| rs6436253 | 2 | 222210670 | G/A | -0.023256 | 0.004878 | 0.022945 | 0.009873 | 0.019792 | 0.009239 | -0.004866 | 0.009922 | 0.010616 | 0.020097 | 0.007176 | 0.018818 | 22.729 | No |
| rs10835498 | 11 | 29258947 | A/G | 0.024376 | 0.005218 | -0.034537 | 0.010431 | -0.012309 | 0.009534 | 0.013644 | 0.010594 | -0.019586 | 0.021203 | -0.002516 | 0.019401 | 21.823 | No |
| rs2348966 | 13 | 90197967 | A/G | -0.051203 | 0.010904 | 0.022894 | 0.022798 | 0.070222 | 0.020859 | -0.011266 | 0.022171 | 0.082264 | 0.046392 | -0.058598 | 0.042491 | 22.051 | No |
| rs6015515 | 20 | 58087626 | T/C | 0.030158 | 0.006396 | -0.022963 | 0.012904 | -0.033864 | 0.011966 | 0.028563 | 0.013006 | -0.017227 | 0.026221 | -0.035500 | 0.024361 | 22.232 | No |

**Table S306:** Ever smoked $\rightarrow$ Drinks per week (5 SNPs, 0 at the stricter selection threshold)

| | | | | Exposure | | | | | | Outcome | | | | | | | |
|---|---|---|---|---|---|---|---|---|---|---|---|---|---|---|---|---|---|
| SNP | Chr | Position (bp) | EA/OA | $\hat{\gamma}_o$ | SE | $\hat{\gamma}_f$ | SE | $\hat{\gamma}_m$ | SE | $\hat{\beta}_o$ | SE | $\hat{\beta}_f$ | SE | $\hat{\beta}_m$ | SE | $F$ | Strict |
| rs78252530 | 1 | 115219844 | A/G | -0.042866 | 0.009030 | 0.045125 | 0.018141 | 0.035761 | 0.017059 | 0.024948 | 0.032229 | -0.026114 | 0.063545 | -0.038690 | 0.059816 | 22.535 | No |
| rs6436253 | 2 | 222210670 | G/A | -0.023256 | 0.004878 | 0.022945 | 0.009873 | 0.019792 | 0.009239 | -0.003912 | 0.017360 | 0.031884 | 0.034922 | -0.033275 | 0.032932 | 22.729 | No |
| rs10835498 | 11 | 29258947 | A/G | 0.024376 | 0.005218 | -0.034537 | 0.010431 | -0.012309 | 0.009534 | 0.000878 | 0.018572 | 0.032621 | 0.036978 | -0.044191 | 0.033712 | 21.823 | No |
| rs2348966 | 13 | 90197967 | A/G | -0.051203 | 0.010904 | 0.022894 | 0.022798 | 0.070222 | 0.020859 | -0.004673 | 0.038064 | 0.010775 | 0.079210 | -0.036552 | 0.072373 | 22.051 | No |
| rs6015515 | 20 | 58087626 | T/C | 0.030158 | 0.006396 | -0.022963 | 0.012904 | -0.033864 | 0.011966 | 0.013798 | 0.022870 | -0.014478 | 0.046064 | 0.000708 | 0.042334 | 22.232 | No |

**Table S307:** Ever smoked $\rightarrow$ Eczema (5 SNPs, 0 at the stricter selection threshold)

| | | | | Exposure | | | | | | Outcome | | | | | | | |
|---|---|---|---|---|---|---|---|---|---|---|---|---|---|---|---|---|---|
| SNP | Chr | Position (bp) | EA/OA | $\hat{\gamma}_o$ | SE | $\hat{\gamma}_f$ | SE | $\hat{\gamma}_m$ | SE | $\hat{\beta}_o$ | SE | $\hat{\beta}_f$ | SE | $\hat{\beta}_m$ | SE | $F$ | Strict |
| rs78252530 | 1 | 115219844 | A/G | -0.042866 | 0.009030 | 0.045125 | 0.018141 | 0.035761 | 0.017059 | 0.000819 | 0.003402 | -0.007667 | 0.006732 | 0.003044 | 0.006316 | 22.535 | No |
| rs6436253 | 2 | 222210670 | G/A | -0.023256 | 0.004878 | 0.022945 | 0.009873 | 0.019792 | 0.009239 | -0.000682 | 0.001837 | -0.003561 | 0.003687 | 0.002957 | 0.003450 | 22.729 | No |
| rs10835498 | 11 | 29258947 | A/G | 0.024376 | 0.005218 | -0.034537 | 0.010431 | -0.012309 | 0.009534 | -0.001775 | 0.001975 | 0.002201 | 0.003890 | 0.001381 | 0.003545 | 21.823 | No |
| rs2348966 | 13 | 90197967 | A/G | -0.051203 | 0.010904 | 0.022894 | 0.022798 | 0.070222 | 0.020859 | -0.001120 | 0.004084 | -0.009692 | 0.008515 | 0.012696 | 0.007793 | 22.051 | No |
| rs6015515 | 20 | 58087626 | T/C | 0.030158 | 0.006396 | -0.022963 | 0.012904 | -0.033864 | 0.011966 | -0.003190 | 0.002415 | 0.004020 | 0.004832 | 0.002306 | 0.004467 | 22.232 | No |

**Table S308:** Ever smoked $\rightarrow$ Educational attainment (5 SNPs, 0 at the stricter selection threshold)

| | | | | Exposure | | | | | | Outcome | | | | | | | |
|---|---|---|---|---|---|---|---|---|---|---|---|---|---|---|---|---|---|
| SNP | Chr | Position (bp) | EA/OA | $\hat{\gamma}_o$ | SE | $\hat{\gamma}_f$ | SE | $\hat{\gamma}_m$ | SE | $\hat{\beta}_o$ | SE | $\hat{\beta}_f$ | SE | $\hat{\beta}_m$ | SE | $F$ | Strict |
| rs78252530 | 1 | 115219844 | A/G | -0.042866 | 0.009030 | 0.045125 | 0.018141 | 0.035761 | 0.017059 | 0.037824 | 0.016823 | -0.006169 | 0.033223 | -0.047576 | 0.031404 | 22.535 | No |
| rs6436253 | 2 | 222210670 | G/A | -0.023256 | 0.004878 | 0.022945 | 0.009873 | 0.019792 | 0.009239 | 0.008571 | 0.009123 | -0.028450 | 0.018172 | 0.011435 | 0.017065 | 22.729 | No |
| rs10835498 | 11 | 29258947 | A/G | 0.024376 | 0.005218 | -0.034537 | 0.010431 | -0.012309 | 0.009534 | -0.020295 | 0.009647 | -0.024788 | 0.019077 | 0.056113 | 0.017524 | 21.823 | No |
| rs2348966 | 13 | 90197967 | A/G | -0.051203 | 0.010904 | 0.022894 | 0.022798 | 0.070222 | 0.020859 | 0.009110 | 0.020393 | -0.084352 | 0.042091 | 0.075170 | 0.038622 | 22.051 | No |
| rs6015515 | 20 | 58087626 | T/C | 0.030158 | 0.006396 | -0.022963 | 0.012904 | -0.033864 | 0.011966 | -0.003537 | 0.011946 | -0.021490 | 0.023721 | 0.028749 | 0.022063 | 22.232 | No |

**Table S309:** Ever smoked $\rightarrow$ Ever used cannabis (5 SNPs, 0 at the stricter selection threshold)

| | | | | Exposure | | | | | | Outcome | | | | | | | |
|---|---|---|---|---|---|---|---|---|---|---|---|---|---|---|---|---|---|
| SNP | Chr | Position (bp) | EA/OA | $\hat{\gamma}_o$ | SE | $\hat{\gamma}_f$ | SE | $\hat{\gamma}_m$ | SE | $\hat{\beta}_o$ | SE | $\hat{\beta}_f$ | SE | $\hat{\beta}_m$ | SE | $F$ | Strict |
| rs78252530 | 1 | 115219844 | A/G | -0.042866 | 0.009030 | 0.045125 | 0.018141 | 0.035761 | 0.017059 | -0.019131 | 0.012571 | 0.002968 | 0.024928 | 0.035575 | 0.023435 | 22.535 | No |
| rs6436253 | 2 | 222210670 | G/A | -0.023256 | 0.004878 | 0.022945 | 0.009873 | 0.019792 | 0.009239 | -0.008379 | 0.006774 | -0.001414 | 0.013692 | 0.013143 | 0.012915 | 22.729 | No |
| rs10835498 | 11 | 29258947 | A/G | 0.024376 | 0.005218 | -0.034537 | 0.010431 | -0.012309 | 0.009534 | 0.008657 | 0.007241 | -0.003429 | 0.014469 | -0.014573 | 0.013198 | 21.823 | No |
| rs2348966 | 13 | 90197967 | A/G | -0.051203 | 0.010904 | 0.022894 | 0.022798 | 0.070222 | 0.020859 | -0.009887 | 0.014849 | -0.000843 | 0.031050 | 0.019936 | 0.028387 | 22.051 | No |
| rs6015515 | 20 | 58087626 | T/C | 0.030158 | 0.006396 | -0.022963 | 0.012904 | -0.033864 | 0.011966 | -0.001937 | 0.008923 | 0.005061 | 0.018030 | -0.004061 | 0.016574 | 22.232 | No |

**Table S310:** Ever smoked $\rightarrow$ $\text{FEV}_1$ (5 SNPs, 0 at the stricter selection threshold)

| | | | | Exposure | | | | | | Outcome | | | | | | | |
|---|---|---|---|---|---|---|---|---|---|---|---|---|---|---|---|---|---|
| SNP | Chr | Position (bp) | EA/OA | $\hat{\gamma}_o$ | SE | $\hat{\gamma}_f$ | SE | $\hat{\gamma}_m$ | SE | $\hat{\beta}_o$ | SE | $\hat{\beta}_f$ | SE | $\hat{\beta}_m$ | SE | $F$ | Strict |
| rs78252530 | 1 | 115219844 | A/G | -0.042866 | 0.009030 | 0.045125 | 0.018141 | 0.035761 | 0.017059 | 0.024622 | 0.017061 | -0.039615 | 0.033812 | -0.008895 | 0.031799 | 22.535 | No |
| rs6436253 | 2 | 222210670 | G/A | -0.023256 | 0.004878 | 0.022945 | 0.009873 | 0.019792 | 0.009239 | 0.004500 | 0.009222 | 0.007238 | 0.018524 | -0.009687 | 0.017318 | 22.729 | No |
| rs10835498 | 11 | 29258947 | A/G | 0.024376 | 0.005218 | -0.034537 | 0.010431 | -0.012309 | 0.009534 | 0.011101 | 0.009868 | -0.031870 | 0.019588 | 0.003351 | 0.017876 | 21.823 | No |
| rs2348966 | 13 | 90197967 | A/G | -0.051203 | 0.010904 | 0.022894 | 0.022798 | 0.070222 | 0.020859 | -0.009810 | 0.020666 | -0.023829 | 0.042479 | 0.038620 | 0.038801 | 22.051 | No |
| rs6015515 | 20 | 58087626 | T/C | 0.030158 | 0.006396 | -0.022963 | 0.012904 | -0.033864 | 0.011966 | 0.006488 | 0.012075 | -0.000823 | 0.024149 | -0.006929 | 0.022362 | 22.232 | No |

**Table S311:** Ever smoked $\rightarrow$ Hay fever (5 SNPs, 0 at the stricter selection threshold)

| | | | | Exposure | | | | | | Outcome | | | | | | | |
|---|---|---|---|---|---|---|---|---|---|---|---|---|---|---|---|---|---|
| SNP | Chr | Position (bp) | EA/OA | $\hat{\gamma}_o$ | SE | $\hat{\gamma}_f$ | SE | $\hat{\gamma}_m$ | SE | $\hat{\beta}_o$ | SE | $\hat{\beta}_f$ | SE | $\hat{\beta}_m$ | SE | $F$ | Strict |
| rs78252530 | 1 | 115219844 | A/G | -0.042866 | 0.009030 | 0.045125 | 0.018141 | 0.035761 | 0.017059 | -0.001065 | 0.007377 | -0.000616 | 0.014985 | 0.003512 | 0.014141 | 22.535 | No |
| rs6436253 | 2 | 222210670 | G/A | -0.023256 | 0.004878 | 0.022945 | 0.009873 | 0.019792 | 0.009239 | 0.000721 | 0.004006 | 0.006430 | 0.008225 | -0.008626 | 0.007711 | 22.729 | No |
| rs10835498 | 11 | 29258947 | A/G | 0.024376 | 0.005218 | -0.034537 | 0.010431 | -0.012309 | 0.009534 | 0.006338 | 0.004294 | -0.010537 | 0.008633 | -0.006396 | 0.007897 | 21.823 | No |
| rs2348966 | 13 | 90197967 | A/G | -0.051203 | 0.010904 | 0.022894 | 0.022798 | 0.070222 | 0.020859 | 0.003402 | 0.008943 | 0.038570 | 0.019045 | -0.043507 | 0.017664 | 22.051 | No |
| rs6015515 | 20 | 58087626 | T/C | 0.030158 | 0.006396 | -0.022963 | 0.012904 | -0.033864 | 0.011966 | -0.002216 | 0.005225 | -0.014177 | 0.010658 | 0.017403 | 0.009935 | 22.232 | No |

**Table S312:** Ever smoked $\rightarrow$ HDL cholesterol (5 SNPs, 0 at the stricter selection threshold)

| | | | | Exposure | | | | | | Outcome | | | | | | | |
|---|---|---|---|---|---|---|---|---|---|---|---|---|---|---|---|---|---|
| SNP | Chr | Position (bp) | EA/OA | $\hat{\gamma}_o$ | SE | $\hat{\gamma}_f$ | SE | $\hat{\gamma}_m$ | SE | $\hat{\beta}_o$ | SE | $\hat{\beta}_f$ | SE | $\hat{\beta}_m$ | SE | $F$ | Strict |
| rs78252530 | 1 | 115219844 | A/G | -0.042866 | 0.009030 | 0.045125 | 0.018141 | 0.035761 | 0.017059 | -0.022676 | 0.019254 | 0.054879 | 0.038239 | -0.001508 | 0.036112 | 22.535 | No |
| rs6436253 | 2 | 222210670 | G/A | -0.023256 | 0.004878 | 0.022945 | 0.009873 | 0.019792 | 0.009239 | 0.007235 | 0.010429 | 0.000731 | 0.021003 | -0.020681 | 0.019688 | 22.729 | No |
| rs10835498 | 11 | 29258947 | A/G | 0.024376 | 0.005218 | -0.034537 | 0.010431 | -0.012309 | 0.009534 | -0.003448 | 0.011123 | -0.009123 | 0.022253 | -0.002642 | 0.020366 | 21.823 | No |
| rs2348966 | 13 | 90197967 | A/G | -0.051203 | 0.010904 | 0.022894 | 0.022798 | 0.070222 | 0.020859 | 0.008480 | 0.023160 | 0.024765 | 0.048807 | -0.038628 | 0.045024 | 22.051 | No |
| rs6015515 | 20 | 58087626 | T/C | 0.030158 | 0.006396 | -0.022963 | 0.012904 | -0.033864 | 0.011966 | -0.014510 | 0.013621 | -0.009580 | 0.027593 | 0.045487 | 0.025662 | 22.232 | No |

**Table S313:** Ever smoked $\rightarrow$ Height (5 SNPs, 0 at the stricter selection threshold)

| | | | | Exposure | | | | | | Outcome | | | | | | | |
|---|---|---|---|---|---|---|---|---|---|---|---|---|---|---|---|---|---|
| SNP | Chr | Position (bp) | EA/OA | $\hat{\gamma}_o$ | SE | $\hat{\gamma}_f$ | SE | $\hat{\gamma}_m$ | SE | $\hat{\beta}_o$ | SE | $\hat{\beta}_f$ | SE | $\hat{\beta}_m$ | SE | $F$ | Strict |
| rs78252530 | 1 | 115219844 | A/G | -0.042866 | 0.009030 | 0.045125 | 0.018141 | 0.035761 | 0.017059 | -0.009210 | 0.015218 | -0.007118 | 0.029693 | 0.029726 | 0.028209 | 22.535 | No |
| rs6436253 | 2 | 222210670 | G/A | -0.023256 | 0.004878 | 0.022945 | 0.009873 | 0.019792 | 0.009239 | 0.003930 | 0.008252 | -0.005641 | 0.016252 | -0.015240 | 0.015317 | 22.729 | No |
| rs10835498 | 11 | 29258947 | A/G | 0.024376 | 0.005218 | -0.034537 | 0.010431 | -0.012309 | 0.009534 | 0.005704 | 0.008684 | -0.012611 | 0.017014 | 0.016854 | 0.015673 | 21.823 | No |
| rs2348966 | 13 | 90197967 | A/G | -0.051203 | 0.010904 | 0.022894 | 0.022798 | 0.070222 | 0.020859 | -0.032151 | 0.018498 | -0.031717 | 0.037769 | 0.095399 | 0.034669 | 22.051 | No |
| rs6015515 | 20 | 58087626 | T/C | 0.030158 | 0.006396 | -0.022963 | 0.012904 | -0.033864 | 0.011966 | -0.007060 | 0.010801 | -0.002524 | 0.021220 | 0.010450 | 0.019759 | 22.232 | No |

**Table S314:** Ever smoked → Hourly income (5 SNPs, 0 at the stricter selection threshold)

| | | | | Exposure | | | | | | Outcome | | | | | | | |
|---|---|---|---|---|---|---|---|---|---|---|---|---|---|---|---|---|---|
| SNP | Chr | Position (bp) | EA/OA | $\hat{\gamma}_o$ | SE | $\hat{\gamma}_f$ | SE | $\hat{\gamma}_m$ | SE | $\hat{\beta}_o$ | SE | $\hat{\beta}_f$ | SE | $\hat{\beta}_m$ | SE | $F$ | Strict |
| rs78252530 | 1 | 115219844 | A/G | -0.042866 | 0.009030 | 0.045125 | 0.018141 | 0.035761 | 0.017059 | -0.009641 | 0.022366 | 0.022323 | 0.040563 | 0.003052 | 0.037573 | 22.535 | No |
| rs6436253 | 2 | 222210670 | G/A | -0.023256 | 0.004878 | 0.022945 | 0.009873 | 0.019792 | 0.009239 | 0.003404 | 0.011934 | -0.016859 | 0.022012 | 0.009133 | 0.020323 | 22.729 | No |
| rs10835498 | 11 | 29258947 | A/G | 0.024376 | 0.005218 | -0.034537 | 0.010431 | -0.012309 | 0.009534 | -0.026346 | 0.012774 | -0.022195 | 0.023312 | 0.067897 | 0.020980 | 21.823 | No |
| rs2348966 | 13 | 90197967 | A/G | -0.051203 | 0.010904 | 0.022894 | 0.022798 | 0.070222 | 0.020859 | -0.005199 | 0.027024 | -0.071798 | 0.051360 | 0.073728 | 0.045943 | 22.051 | No |
| rs6015515 | 20 | 58087626 | T/C | 0.030158 | 0.006396 | -0.022963 | 0.012904 | -0.033864 | 0.011966 | 0.004907 | 0.015711 | -0.007904 | 0.028852 | -0.014349 | 0.026463 | 22.232 | No |

**Table S315:** Ever smoked → Household income (5 SNPs, 0 at the stricter selection threshold)

| | | | | Exposure | | | | | | Outcome | | | | | | | |
|---|---|---|---|---|---|---|---|---|---|---|---|---|---|---|---|---|---|
| SNP | Chr | Position (bp) | EA/OA | $\hat{\gamma}_o$ | SE | $\hat{\gamma}_f$ | SE | $\hat{\gamma}_m$ | SE | $\hat{\beta}_o$ | SE | $\hat{\beta}_f$ | SE | $\hat{\beta}_m$ | SE | $F$ | Strict |
| rs78252530 | 1 | 115219844 | A/G | -0.042866 | 0.009030 | 0.045125 | 0.018141 | 0.035761 | 0.017059 | 0.009098 | 0.017936 | -0.028041 | 0.035142 | -0.004862 | 0.032917 | 22.535 | No |
| rs6436253 | 2 | 222210670 | G/A | -0.023256 | 0.004878 | 0.022945 | 0.009873 | 0.019792 | 0.009239 | -0.005317 | 0.009745 | -0.006649 | 0.019227 | 0.007238 | 0.017916 | 22.729 | No |
| rs10835498 | 11 | 29258947 | A/G | 0.024376 | 0.005218 | -0.034537 | 0.010431 | -0.012309 | 0.009534 | 0.015666 | 0.010391 | -0.046949 | 0.020378 | 0.013451 | 0.018584 | 21.823 | No |
| rs2348966 | 13 | 90197967 | A/G | -0.051203 | 0.010904 | 0.022894 | 0.022798 | 0.070222 | 0.020859 | 0.035621 | 0.021697 | -0.069918 | 0.044072 | 0.002973 | 0.040258 | 22.051 | No |
| rs6015515 | 20 | 58087626 | T/C | 0.030158 | 0.006396 | -0.022963 | 0.012904 | -0.033864 | 0.011966 | 0.028538 | 0.012797 | -0.046596 | 0.025082 | -0.015669 | 0.023239 | 22.232 | No |

**Table S316:** Ever smoked → Migraine (5 SNPs, 0 at the stricter selection threshold)

| | | | | Exposure | | | | | | Outcome | | | | | | | |
|---|---|---|---|---|---|---|---|---|---|---|---|---|---|---|---|---|---|
| SNP | Chr | Position (bp) | EA/OA | $\hat{\gamma}_o$ | SE | $\hat{\gamma}_f$ | SE | $\hat{\gamma}_m$ | SE | $\hat{\beta}_o$ | SE | $\hat{\beta}_f$ | SE | $\hat{\beta}_m$ | SE | $F$ | Strict |
| rs78252530 | 1 | 115219844 | A/G | -0.042866 | 0.009030 | 0.045125 | 0.018141 | 0.035761 | 0.017059 | 0.002666 | 0.005860 | -0.011588 | 0.011604 | 0.007755 | 0.010917 | 22.535 | No |
| rs6436253 | 2 | 222210670 | G/A | -0.023256 | 0.004878 | 0.022945 | 0.009873 | 0.019792 | 0.009239 | -0.001005 | 0.003170 | -0.005032 | 0.006344 | 0.008510 | 0.005930 | 22.729 | No |
| rs10835498 | 11 | 29258947 | A/G | 0.024376 | 0.005218 | -0.034537 | 0.010431 | -0.012309 | 0.009534 | 0.000428 | 0.003414 | -0.002241 | 0.006712 | 0.000294 | 0.006130 | 21.823 | No |
| rs2348966 | 13 | 90197967 | A/G | -0.051203 | 0.010904 | 0.022894 | 0.022798 | 0.070222 | 0.020859 | -0.000686 | 0.007086 | -0.020923 | 0.014772 | 0.021839 | 0.013540 | 22.051 | No |
| rs6015515 | 20 | 58087626 | T/C | 0.030158 | 0.006396 | -0.022963 | 0.012904 | -0.033864 | 0.011966 | 0.001457 | 0.004158 | 0.012139 | 0.008315 | -0.015226 | 0.007697 | 22.232 | No |

**Table S317:** Ever smoked → Morningness (5 SNPs, 0 at the stricter selection threshold)

| | | | | Exposure | | | | | | Outcome | | | | | | | |
|---|---|---|---|---|---|---|---|---|---|---|---|---|---|---|---|---|---|
| SNP | Chr | Position (bp) | EA/OA | $\hat{\gamma}_o$ | SE | $\hat{\gamma}_f$ | SE | $\hat{\gamma}_m$ | SE | $\hat{\beta}_o$ | SE | $\hat{\beta}_f$ | SE | $\hat{\beta}_m$ | SE | $F$ | Strict |
| rs78252530 | 1 | 115219844 | A/G | -0.042866 | 0.009030 | 0.045125 | 0.018141 | 0.035761 | 0.017059 | 0.012326 | 0.018479 | 0.037580 | 0.036760 | -0.053522 | 0.034551 | 22.535 | No |
| rs6436253 | 2 | 222210670 | G/A | -0.023256 | 0.004878 | 0.022945 | 0.009873 | 0.019792 | 0.009239 | 0.011547 | 0.009977 | -0.015338 | 0.020023 | -0.000178 | 0.018725 | 22.729 | No |
| rs10835498 | 11 | 29258947 | A/G | 0.024376 | 0.005218 | -0.034537 | 0.010431 | -0.012309 | 0.009534 | 0.005146 | 0.010708 | -0.010327 | 0.021172 | 0.003971 | 0.019322 | 21.823 | No |
| rs2348966 | 13 | 90197967 | A/G | -0.051203 | 0.010904 | 0.022894 | 0.022798 | 0.070222 | 0.020859 | 0.013138 | 0.022296 | 0.040478 | 0.046255 | -0.062343 | 0.042242 | 22.051 | No |
| rs6015515 | 20 | 58087626 | T/C | 0.030158 | 0.006396 | -0.022963 | 0.012904 | -0.033864 | 0.011966 | 0.002685 | 0.013085 | -0.008379 | 0.026168 | 0.010275 | 0.024254 | 22.232 | No |

**Table S318:** Ever smoked → Myopia (5 SNPs, 0 at the stricter selection threshold)

| | | | | Exposure | | | | | | Outcome | | | | | | | |
|---|---|---|---|---|---|---|---|---|---|---|---|---|---|---|---|---|---|
| SNP | Chr | Position (bp) | EA/OA | $\hat{\gamma}_o$ | SE | $\hat{\gamma}_f$ | SE | $\hat{\gamma}_m$ | SE | $\hat{\beta}_o$ | SE | $\hat{\beta}_f$ | SE | $\hat{\beta}_m$ | SE | $F$ | Strict |
| rs78252530 | 1 | 115219844 | A/G | -0.042866 | 0.009030 | 0.045125 | 0.018141 | 0.035761 | 0.017059 | -0.011268 | 0.013559 | 0.029688 | 0.023407 | -0.009348 | 0.021932 | 22.535 | No |
| rs6436253 | 2 | 222210670 | G/A | -0.023256 | 0.004878 | 0.022945 | 0.009873 | 0.019792 | 0.009239 | -0.003046 | 0.007393 | 0.010325 | 0.013068 | -0.004313 | 0.012113 | 22.729 | No |
| rs10835498 | 11 | 29258947 | A/G | 0.024376 | 0.005218 | -0.034537 | 0.010431 | -0.012309 | 0.009534 | -0.005543 | 0.007985 | 0.003447 | 0.014038 | 0.005890 | 0.012686 | 21.823 | No |
| rs2348966 | 13 | 90197967 | A/G | -0.051203 | 0.010904 | 0.022894 | 0.022798 | 0.070222 | 0.020859 | -0.015625 | 0.016797 | 0.010039 | 0.031028 | 0.023858 | 0.027431 | 22.051 | No |
| rs6015515 | 20 | 58087626 | T/C | 0.030158 | 0.006396 | -0.022963 | 0.012904 | -0.033864 | 0.011966 | 0.016308 | 0.009654 | -0.025006 | 0.017029 | -0.015432 | 0.015723 | 22.232 | No |

**Table S319:** Ever smoked → Neuroticism (5 SNPs, 0 at the stricter selection threshold)

| | | | | Exposure | | | | | | Outcome | | | | | | | |
|---|---|---|---|---|---|---|---|---|---|---|---|---|---|---|---|---|---|
| SNP | Chr | Position (bp) | EA/OA | $\hat{\gamma}_o$ | SE | $\hat{\gamma}_f$ | SE | $\hat{\gamma}_m$ | SE | $\hat{\beta}_o$ | SE | $\hat{\beta}_f$ | SE | $\hat{\beta}_m$ | SE | $F$ | Strict |
| rs78252530 | 1 | 115219844 | A/G | -0.042866 | 0.009030 | 0.045125 | 0.018141 | 0.035761 | 0.017059 | 0.014303 | 0.020402 | -0.028884 | 0.039864 | 0.005502 | 0.037404 | 22.535 | No |
| rs6436253 | 2 | 222210670 | G/A | -0.023256 | 0.004878 | 0.022945 | 0.009873 | 0.019792 | 0.009239 | -0.008328 | 0.010989 | 0.006561 | 0.021775 | 0.012552 | 0.020310 | 22.729 | No |
| rs10835498 | 11 | 29258947 | A/G | 0.024376 | 0.005218 | -0.034537 | 0.010431 | -0.012309 | 0.009534 | -0.006991 | 0.011803 | 0.003071 | 0.023090 | 0.008912 | 0.021091 | 21.823 | No |
| rs2348966 | 13 | 90197967 | A/G | -0.051203 | 0.010904 | 0.022894 | 0.022798 | 0.070222 | 0.020859 | -0.006380 | 0.024543 | 0.027047 | 0.049886 | -0.011215 | 0.045628 | 22.051 | No |
| rs6015515 | 20 | 58087626 | T/C | 0.030158 | 0.006396 | -0.022963 | 0.012904 | -0.033864 | 0.011966 | -0.009433 | 0.014451 | 0.002474 | 0.028669 | 0.010870 | 0.026495 | 22.232 | No |

**Table S320:** Ever smoked → Non-HDL cholesterol (5 SNPs, 0 at the stricter selection threshold)

| | | | | Exposure | | | | | | Outcome | | | | | | | |
|---|---|---|---|---|---|---|---|---|---|---|---|---|---|---|---|---|---|
| SNP | Chr | Position (bp) | EA/OA | $\hat{\gamma}_o$ | SE | $\hat{\gamma}_f$ | SE | $\hat{\gamma}_m$ | SE | $\hat{\beta}_o$ | SE | $\hat{\beta}_f$ | SE | $\hat{\beta}_m$ | SE | $F$ | Strict |
| rs78252530 | 1 | 115219844 | A/G | -0.042866 | 0.009030 | 0.045125 | 0.018141 | 0.035761 | 0.017059 | 0.021193 | 0.018609 | -0.011354 | 0.037252 | -0.020771 | 0.035128 | 22.535 | No |
| rs6436253 | 2 | 222210670 | G/A | -0.023256 | 0.004878 | 0.022945 | 0.009873 | 0.019792 | 0.009239 | 0.001628 | 0.010106 | -0.019339 | 0.020330 | 0.018873 | 0.019044 | 22.729 | No |
| rs10835498 | 11 | 29258947 | A/G | 0.024376 | 0.005218 | -0.034537 | 0.010431 | -0.012309 | 0.009534 | 0.006778 | 0.010770 | 0.012308 | 0.021516 | -0.023869 | 0.019682 | 21.823 | No |
| rs2348966 | 13 | 90197967 | A/G | -0.051203 | 0.010904 | 0.022894 | 0.022798 | 0.070222 | 0.020859 | 0.006081 | 0.022465 | -0.001759 | 0.047025 | -0.014522 | 0.043287 | 22.051 | No |
| rs6015515 | 20 | 58087626 | T/C | 0.030158 | 0.006396 | -0.022963 | 0.012904 | -0.033864 | 0.011966 | -0.019137 | 0.013220 | 0.024248 | 0.026678 | 0.002961 | 0.024773 | 22.232 | No |

**Table S321:** Ever smoked → Number of children (5 SNPs, 0 at the stricter selection threshold)

| | | | | Exposure | | | | | | Outcome | | | | | | | |
|---|---|---|---|---|---|---|---|---|---|---|---|---|---|---|---|---|---|
| SNP | Chr | Position (bp) | EA/OA | $\hat{\gamma}_o$ | SE | $\hat{\gamma}_f$ | SE | $\hat{\gamma}_m$ | SE | $\hat{\beta}_o$ | SE | $\hat{\beta}_f$ | SE | $\hat{\beta}_m$ | SE | $F$ | Strict |
| rs78252530 | 1 | 115219844 | A/G | -0.042866 | 0.009030 | 0.045125 | 0.018141 | 0.035761 | 0.017059 | 0.044454 | 0.018296 | -0.043957 | 0.036434 | -0.049772 | 0.034244 | 22.535 | No |
| rs6436253 | 2 | 222210670 | G/A | -0.023256 | 0.004878 | 0.022945 | 0.009873 | 0.019792 | 0.009239 | 0.002879 | 0.009877 | -0.000467 | 0.019843 | -0.012694 | 0.018563 | 22.729 | No |
| rs10835498 | 11 | 29258947 | A/G | 0.024376 | 0.005218 | -0.034537 | 0.010431 | -0.012309 | 0.009534 | -0.013226 | 0.010598 | 0.040645 | 0.020973 | -0.006672 | 0.019145 | 21.823 | No |
| rs2348966 | 13 | 90197967 | A/G | -0.051203 | 0.010904 | 0.022894 | 0.022798 | 0.070222 | 0.020859 | -0.042708 | 0.022084 | 0.012202 | 0.045879 | 0.068892 | 0.041924 | 22.051 | No |
| rs6015515 | 20 | 58087626 | T/C | 0.030158 | 0.006396 | -0.022963 | 0.012904 | -0.033864 | 0.011966 | 0.020473 | 0.012961 | -0.000504 | 0.025940 | -0.042419 | 0.024036 | 22.232 | No |

**Table S322:** Ever smoked $\rightarrow$ Self-rated health (5 SNPs, 0 at the stricter selection threshold)

| | | | | Exposure | | | | | | Outcome | | | | | | | |
|---|---|---|---|---|---|---|---|---|---|---|---|---|---|---|---|---|---|
| SNP | Chr | Position (bp) | EA/OA | $\hat{\gamma}_o$ | SE | $\hat{\gamma}_f$ | SE | $\hat{\gamma}_m$ | SE | $\hat{\beta}_o$ | SE | $\hat{\beta}_f$ | SE | $\hat{\beta}_m$ | SE | $F$ | Strict |
| rs78252530 | 1 | 115219844 | A/G | -0.042866 | 0.009030 | 0.045125 | 0.018141 | 0.035761 | 0.017059 | -0.014817 | 0.018382 | -0.030289 | 0.036568 | 0.052426 | 0.034382 | 22.535 | No |
| rs6436253 | 2 | 222210670 | G/A | -0.023256 | 0.004878 | 0.022945 | 0.009873 | 0.019792 | 0.009239 | 0.009575 | 0.009926 | -0.013043 | 0.019910 | -0.015183 | 0.018629 | 22.729 | No |
| rs10835498 | 11 | 29258947 | A/G | 0.024376 | 0.005218 | -0.034537 | 0.010431 | -0.012309 | 0.009534 | 0.007765 | 0.010636 | -0.037078 | 0.021047 | 0.006962 | 0.019222 | 21.823 | No |
| rs2348966 | 13 | 90197967 | A/G | -0.051203 | 0.010904 | 0.022894 | 0.022798 | 0.070222 | 0.020859 | 0.005479 | 0.022210 | -0.030584 | 0.046028 | 0.004241 | 0.042039 | 22.051 | No |
| rs6015515 | 20 | 58087626 | T/C | 0.030158 | 0.006396 | -0.022963 | 0.012904 | -0.033864 | 0.011966 | 0.013534 | 0.013017 | -0.034302 | 0.026018 | 0.004249 | 0.024134 | 22.232 | No |

**Table S323:** Ever smoked $\rightarrow$ Subjective well-being (5 SNPs, 0 at the stricter selection threshold)

| | | | | Exposure | | | | | | Outcome | | | | | | | |
|---|---|---|---|---|---|---|---|---|---|---|---|---|---|---|---|---|---|
| SNP | Chr | Position (bp) | EA/OA | $\hat{\gamma}_o$ | SE | $\hat{\gamma}_f$ | SE | $\hat{\gamma}_m$ | SE | $\hat{\beta}_o$ | SE | $\hat{\beta}_f$ | SE | $\hat{\beta}_m$ | SE | $F$ | Strict |
| rs78252530 | 1 | 115219844 | A/G | -0.042866 | 0.009030 | 0.045125 | 0.018141 | 0.035761 | 0.017059 | -0.066532 | 0.029450 | 0.096047 | 0.056950 | 0.024725 | 0.054403 | 22.535 | No |
| rs6436253 | 2 | 222210670 | G/A | -0.023256 | 0.004878 | 0.022945 | 0.009873 | 0.019792 | 0.009239 | -0.000246 | 0.015962 | -0.025353 | 0.032027 | 0.020399 | 0.030303 | 22.729 | No |
| rs10835498 | 11 | 29258947 | A/G | 0.024376 | 0.005218 | -0.034537 | 0.010431 | -0.012309 | 0.009534 | -0.022689 | 0.017206 | 0.000414 | 0.033640 | 0.034762 | 0.031149 | 21.823 | No |
| rs2348966 | 13 | 90197967 | A/G | -0.051203 | 0.010904 | 0.022894 | 0.022798 | 0.070222 | 0.020859 | -0.003191 | 0.035811 | 0.028568 | 0.073484 | -0.047860 | 0.067143 | 22.051 | No |
| rs6015515 | 20 | 58087626 | T/C | 0.030158 | 0.006396 | -0.022963 | 0.012904 | -0.033864 | 0.011966 | -0.027390 | 0.021090 | 0.049896 | 0.041454 | -0.000320 | 0.038936 | 22.232 | No |

**Table S324:** Ever smoked $\rightarrow$ Systolic blood pressure (5 SNPs, 0 at the stricter selection threshold)

| | | | | Exposure | | | | | | Outcome | | | | | | | |
|---|---|---|---|---|---|---|---|---|---|---|---|---|---|---|---|---|---|
| SNP | Chr | Position (bp) | EA/OA | $\hat{\gamma}_o$ | SE | $\hat{\gamma}_f$ | SE | $\hat{\gamma}_m$ | SE | $\hat{\beta}_o$ | SE | $\hat{\beta}_f$ | SE | $\hat{\beta}_m$ | SE | $F$ | Strict |
| rs78252530 | 1 | 115219844 | A/G | -0.042866 | 0.009030 | 0.045125 | 0.018141 | 0.035761 | 0.017059 | 0.001121 | 0.018349 | 0.003782 | 0.036674 | -0.006085 | 0.034524 | 22.535 | No |
| rs6436253 | 2 | 222210670 | G/A | -0.023256 | 0.004878 | 0.022945 | 0.009873 | 0.019792 | 0.009239 | -0.011876 | 0.009921 | 0.011452 | 0.020038 | 0.012383 | 0.018761 | 22.729 | No |
| rs10835498 | 11 | 29258947 | A/G | 0.024376 | 0.005218 | -0.034537 | 0.010431 | -0.012309 | 0.009534 | 0.011772 | 0.010594 | 0.003282 | 0.021143 | -0.019033 | 0.019340 | 21.823 | No |
| rs2348966 | 13 | 90197967 | A/G | -0.051203 | 0.010904 | 0.022894 | 0.022798 | 0.070222 | 0.020859 | 0.017216 | 0.022173 | 0.015037 | 0.046288 | -0.052700 | 0.042386 | 22.051 | No |
| rs6015515 | 20 | 58087626 | T/C | 0.030158 | 0.006396 | -0.022963 | 0.012904 | -0.033864 | 0.011966 | 0.019476 | 0.013011 | -0.010705 | 0.026153 | -0.028705 | 0.024291 | 22.232 | No |

### Ever used cannabis

**Table S325:** Ever used cannabis → Age at first birth (4 SNPs, 0 at the stricter selection threshold)

| | | | | Exposure | | | | | | Outcome | | | | | | | |
|---|---|---|---|---|---|---|---|---|---|---|---|---|---|---|---|---|---|
| SNP | Chr | Position (bp) | EA/OA | $\hat{\gamma}_o$ | SE | $\hat{\gamma}_f$ | SE | $\hat{\gamma}_m$ | SE | $\hat{\beta}_o$ | SE | $\hat{\beta}_f$ | SE | $\hat{\beta}_m$ | SE | $F$ | Strict |
| rs75839271 | 4 | 125950400 | A/G | 0.054130 | 0.011705 | -0.060446 | 0.023335 | -0.039641 | 0.021998 | -0.006270 | 0.026831 | -0.056568 | 0.055466 | 0.071449 | 0.051472 | 21.386 | No |
| rs1227066 | 10 | 73489704 | G/C | 0.046004 | 0.008973 | -0.029748 | 0.018323 | -0.061067 | 0.016954 | 0.031582 | 0.020283 | -0.014912 | 0.043047 | -0.043002 | 0.039623 | 26.285 | No |
| rs73201038 | 12 | 114015641 | T/C | 0.055654 | 0.011699 | -0.030456 | 0.024172 | -0.063437 | 0.022598 | -0.037210 | 0.026323 | -0.060267 | 0.056060 | 0.103607 | 0.050478 | 22.631 | No |
| rs9616016 | 22 | 46883806 | G/C | 0.051240 | 0.010743 | -0.073042 | 0.021999 | -0.029073 | 0.020576 | -0.007593 | 0.024255 | 0.001806 | 0.050756 | 0.028431 | 0.047062 | 22.749 | No |

**Table S326:** Ever used cannabis → Age at menarche (4 SNPs, 0 at the stricter selection threshold)

| | | | | Exposure | | | | | | Outcome | | | | | | | |
|---|---|---|---|---|---|---|---|---|---|---|---|---|---|---|---|---|---|
| SNP | Chr | Position (bp) | EA/OA | $\hat{\gamma}_o$ | SE | $\hat{\gamma}_f$ | SE | $\hat{\gamma}_m$ | SE | $\hat{\beta}_o$ | SE | $\hat{\beta}_f$ | SE | $\hat{\beta}_m$ | SE | $F$ | Strict |
| rs75839271 | 4 | 125950400 | A/G | 0.054130 | 0.011705 | -0.060446 | 0.023335 | -0.039641 | 0.021998 | -0.050004 | 0.022728 | 0.059799 | 0.045635 | 0.025690 | 0.042461 | 21.386 | No |
| rs1227066 | 10 | 73489704 | G/C | 0.046004 | 0.008973 | -0.029748 | 0.018323 | -0.061067 | 0.016954 | -0.025820 | 0.017278 | 0.025455 | 0.034768 | 0.021571 | 0.032107 | 26.285 | No |
| rs73201038 | 12 | 114015641 | T/C | 0.055654 | 0.011699 | -0.030456 | 0.024172 | -0.063437 | 0.022598 | -0.033428 | 0.022622 | -0.052446 | 0.045562 | 0.121869 | 0.041225 | 22.631 | No |
| rs9616016 | 22 | 46883806 | G/C | 0.051240 | 0.010743 | -0.073042 | 0.021999 | -0.029073 | 0.020576 | 0.012950 | 0.020696 | 0.006918 | 0.041587 | -0.009616 | 0.038329 | 22.749 | No |

**Table S327:** Ever used cannabis → Asthma (4 SNPs, 0 at the stricter selection threshold)

| | | | | Exposure | | | | | | Outcome | | | | | | | |
|---|---|---|---|---|---|---|---|---|---|---|---|---|---|---|---|---|---|
| SNP | Chr | Position (bp) | EA/OA | $\hat{\gamma}_o$ | SE | $\hat{\gamma}_f$ | SE | $\hat{\gamma}_m$ | SE | $\hat{\beta}_o$ | SE | $\hat{\beta}_f$ | SE | $\hat{\beta}_m$ | SE | $F$ | Strict |
| rs75839271 | 4 | 125950400 | A/G | 0.054130 | 0.011705 | -0.060446 | 0.023335 | -0.039641 | 0.021998 | -0.013527 | 0.006419 | 0.018590 | 0.012719 | 0.003392 | 0.011856 | 21.386 | No |
| rs1227066 | 10 | 73489704 | G/C | 0.046004 | 0.008973 | -0.029748 | 0.018323 | -0.061067 | 0.016954 | -0.002307 | 0.004874 | 0.009135 | 0.009773 | -0.008438 | 0.009084 | 26.285 | No |
| rs73201038 | 12 | 114015641 | T/C | 0.055654 | 0.011699 | -0.030456 | 0.024172 | -0.063437 | 0.022598 | -0.009248 | 0.006428 | 0.012941 | 0.012940 | 0.008076 | 0.011882 | 22.631 | No |
| rs9616016 | 22 | 46883806 | G/C | 0.051240 | 0.010743 | -0.073042 | 0.021999 | -0.029073 | 0.020576 | 0.004501 | 0.005846 | 0.004807 | 0.011879 | -0.012238 | 0.010920 | 22.749 | No |

**Table S328:** Ever used cannabis → BMI (4 SNPs, 0 at the stricter selection threshold)

| | | | | Exposure | | | | | | Outcome | | | | | | | |
|---|---|---|---|---|---|---|---|---|---|---|---|---|---|---|---|---|---|
| SNP | Chr | Position (bp) | EA/OA | $\hat{\gamma}_o$ | SE | $\hat{\gamma}_f$ | SE | $\hat{\gamma}_m$ | SE | $\hat{\beta}_o$ | SE | $\hat{\beta}_f$ | SE | $\hat{\beta}_m$ | SE | $F$ | Strict |
| rs75839271 | 4 | 125950400 | A/G | 0.054130 | 0.011705 | -0.060446 | 0.023335 | -0.039641 | 0.021998 | 0.020474 | 0.016589 | -0.017432 | 0.033203 | -0.015933 | 0.031036 | 21.386 | No |
| rs1227066 | 10 | 73489704 | G/C | 0.046004 | 0.008973 | -0.029748 | 0.018323 | -0.061067 | 0.016954 | 0.004011 | 0.012605 | 0.018009 | 0.025507 | -0.028062 | 0.023747 | 26.285 | No |
| rs73201038 | 12 | 114015641 | T/C | 0.055654 | 0.011699 | -0.030456 | 0.024172 | -0.063437 | 0.022598 | 0.004045 | 0.016631 | -0.029844 | 0.033824 | 0.054481 | 0.031135 | 22.631 | No |
| rs9616016 | 22 | 46883806 | G/C | 0.051240 | 0.010743 | -0.073042 | 0.021999 | -0.029073 | 0.020576 | 0.011472 | 0.015146 | 0.018484 | 0.031038 | -0.043258 | 0.028601 | 22.749 | No |

**Table S329:** Ever used cannabis → Cigarettes per day (4 SNPs, 0 at the stricter selection threshold)

| | | | | Exposure | | | | | | Outcome | | | | | | | |
|---|---|---|---|---|---|---|---|---|---|---|---|---|---|---|---|---|---|
| SNP | Chr | Position (bp) | EA/OA | $\hat{\gamma}_o$ | SE | $\hat{\gamma}_f$ | SE | $\hat{\gamma}_m$ | SE | $\hat{\beta}_o$ | SE | $\hat{\beta}_f$ | SE | $\hat{\beta}_m$ | SE | $F$ | Strict |
| rs75839271 | 4 | 125950400 | A/G | 0.054130 | 0.011705 | -0.060446 | 0.023335 | -0.039641 | 0.021998 | -0.018643 | 0.030727 | 0.112027 | 0.063913 | -0.074054 | 0.061390 | 21.386 | No |
| rs1227066 | 10 | 73489704 | G/C | 0.046004 | 0.008973 | -0.029748 | 0.018323 | -0.061067 | 0.016954 | 0.005320 | 0.023339 | -0.007481 | 0.048971 | -0.007532 | 0.045164 | 26.285 | No |
| rs73201038 | 12 | 114015641 | T/C | 0.055654 | 0.011699 | -0.030456 | 0.024172 | -0.063437 | 0.022598 | -0.037003 | 0.031289 | 0.046960 | 0.066485 | 0.022025 | 0.061367 | 22.631 | No |
| rs9616016 | 22 | 46883806 | G/C | 0.051240 | 0.010743 | -0.073042 | 0.021999 | -0.029073 | 0.020576 | -0.042012 | 0.028256 | 0.057292 | 0.060433 | 0.012293 | 0.056301 | 22.749 | No |

**Table S330:** Ever used cannabis → Cognitive performance (4 SNPs, 0 at the stricter selection threshold)

| | | | | Exposure | | | | | | Outcome | | | | | | | |
|---|---|---|---|---|---|---|---|---|---|---|---|---|---|---|---|---|---|
| SNP | Chr | Position (bp) | EA/OA | $\hat{\gamma}_o$ | SE | $\hat{\gamma}_f$ | SE | $\hat{\gamma}_m$ | SE | $\hat{\beta}_o$ | SE | $\hat{\beta}_f$ | SE | $\hat{\beta}_m$ | SE | $F$ | Strict |
| rs75839271 | 4 | 125950400 | A/G | 0.054130 | 0.011705 | -0.060446 | 0.023335 | -0.039641 | 0.021998 | -0.014641 | 0.027084 | 0.009539 | 0.052726 | 0.016876 | 0.049789 | 21.386 | No |
| rs1227066 | 10 | 73489704 | G/C | 0.046004 | 0.008973 | -0.029748 | 0.018323 | -0.061067 | 0.016954 | -0.011145 | 0.020275 | -0.014183 | 0.040368 | 0.035369 | 0.037982 | 26.285 | No |
| rs73201038 | 12 | 114015641 | T/C | 0.055654 | 0.011699 | -0.030456 | 0.024172 | -0.063437 | 0.022598 | 0.008405 | 0.026697 | -0.023164 | 0.054492 | -0.006116 | 0.051127 | 22.631 | No |
| rs9616016 | 22 | 46883806 | G/C | 0.051240 | 0.010743 | -0.073042 | 0.021999 | -0.029073 | 0.020576 | -0.033340 | 0.024222 | 0.021874 | 0.048328 | 0.027607 | 0.045326 | 22.749 | No |

**Table S331:** Ever used cannabis → Depressive symptoms (4 SNPs, 0 at the stricter selection threshold)

| | | | | Exposure | | | | | | Outcome | | | | | | | |
|---|---|---|---|---|---|---|---|---|---|---|---|---|---|---|---|---|---|
| SNP | Chr | Position (bp) | EA/OA | $\hat{\gamma}_o$ | SE | $\hat{\gamma}_f$ | SE | $\hat{\gamma}_m$ | SE | $\hat{\beta}_o$ | SE | $\hat{\beta}_f$ | SE | $\hat{\beta}_m$ | SE | $F$ | Strict |
| rs75839271 | 4 | 125950400 | A/G | 0.054130 | 0.011705 | -0.060446 | 0.023335 | -0.039641 | 0.021998 | 0.016400 | 0.017788 | 0.008822 | 0.035236 | -0.033013 | 0.032847 | 21.386 | No |
| rs1227066 | 10 | 73489704 | G/C | 0.046004 | 0.008973 | -0.029748 | 0.018323 | -0.061067 | 0.016954 | -0.018791 | 0.013592 | 0.018428 | 0.027160 | 0.009539 | 0.025209 | 26.285 | No |
| rs73201038 | 12 | 114015641 | T/C | 0.055654 | 0.011699 | -0.030456 | 0.024172 | -0.063437 | 0.022598 | 0.001325 | 0.017840 | -0.100287 | 0.035905 | 0.103497 | 0.033027 | 22.631 | No |
| rs9616016 | 22 | 46883806 | G/C | 0.051240 | 0.010743 | -0.073042 | 0.021999 | -0.029073 | 0.020576 | -0.009123 | 0.016226 | 0.048032 | 0.032934 | -0.028254 | 0.030243 | 22.749 | No |

**Table S332:** Ever used cannabis → Diastolic blood pressure (4 SNPs, 0 at the stricter selection threshold)

| | | | | Exposure | | | | | | Outcome | | | | | | | |
|---|---|---|---|---|---|---|---|---|---|---|---|---|---|---|---|---|---|
| SNP | Chr | Position (bp) | EA/OA | $\hat{\gamma}_o$ | SE | $\hat{\gamma}_f$ | SE | $\hat{\gamma}_m$ | SE | $\hat{\beta}_o$ | SE | $\hat{\beta}_f$ | SE | $\hat{\beta}_m$ | SE | $F$ | Strict |
| rs75839271 | 4 | 125950400 | A/G | 0.054130 | 0.011705 | -0.060446 | 0.023335 | -0.039641 | 0.021998 | 0.018442 | 0.017195 | -0.030964 | 0.034444 | -0.003490 | 0.032168 | 21.386 | No |
| rs1227066 | 10 | 73489704 | G/C | 0.046004 | 0.008973 | -0.029748 | 0.018323 | -0.061067 | 0.016954 | 0.029960 | 0.013034 | -0.017729 | 0.026446 | -0.034436 | 0.024626 | 26.285 | No |
| rs73201038 | 12 | 114015641 | T/C | 0.055654 | 0.011699 | -0.030456 | 0.024172 | -0.063437 | 0.022598 | -0.016157 | 0.017209 | -0.022898 | 0.035077 | 0.055266 | 0.032243 | 22.631 | No |
| rs9616016 | 22 | 46883806 | G/C | 0.051240 | 0.010743 | -0.073042 | 0.021999 | -0.029073 | 0.020576 | -0.012516 | 0.015664 | -0.022368 | 0.032243 | 0.043993 | 0.029733 | 22.749 | No |

**Table S333:** Ever used cannabis → Drinks per week (4 SNPs, 0 at the stricter selection threshold)

| | | | | Exposure | | | | | | Outcome | | | | | | | |
|---|---|---|---|---|---|---|---|---|---|---|---|---|---|---|---|---|---|
| SNP | Chr | Position (bp) | EA/OA | $\hat{\gamma}_o$ | SE | $\hat{\gamma}_f$ | SE | $\hat{\gamma}_m$ | SE | $\hat{\beta}_o$ | SE | $\hat{\beta}_f$ | SE | $\hat{\beta}_m$ | SE | $F$ | Strict |
| rs75839271 | 4 | 125950400 | A/G | 0.054130 | 0.011705 | -0.060446 | 0.023335 | -0.039641 | 0.021998 | 0.060640 | 0.030049 | -0.048261 | 0.059626 | -0.062500 | 0.056185 | 21.386 | No |
| rs1227066 | 10 | 73489704 | G/C | 0.046004 | 0.008973 | -0.029748 | 0.018323 | -0.061067 | 0.016954 | 0.031737 | 0.023024 | -0.097333 | 0.046839 | 0.027487 | 0.043318 | 26.285 | No |
| rs73201038 | 12 | 114015641 | T/C | 0.055654 | 0.011699 | -0.030456 | 0.024172 | -0.063437 | 0.022598 | 0.057585 | 0.030020 | -0.118126 | 0.061693 | -0.005372 | 0.057640 | 22.631 | No |
| rs9616016 | 22 | 46883806 | G/C | 0.051240 | 0.010743 | -0.073042 | 0.021999 | -0.029073 | 0.020576 | 0.006824 | 0.027533 | 0.066471 | 0.056102 | -0.055751 | 0.052451 | 22.749 | No |

**Table S334:** Ever used cannabis → Eczema (4 SNPs, 0 at the stricter selection threshold)

| | | | | Exposure | | | | | | Outcome | | | | | | | |
|---|---|---|---|---|---|---|---|---|---|---|---|---|---|---|---|---|---|
| SNP | Chr | Position (bp) | EA/OA | $\hat{\gamma}_o$ | SE | $\hat{\gamma}_f$ | SE | $\hat{\gamma}_m$ | SE | $\hat{\beta}_o$ | SE | $\hat{\beta}_f$ | SE | $\hat{\beta}_m$ | SE | $F$ | Strict |
| rs75839271 | 4 | 125950400 | A/G | 0.054130 | 0.011705 | -0.060446 | 0.023335 | -0.039641 | 0.021998 | 0.003556 | 0.003183 | -0.001361 | 0.006255 | -0.005768 | 0.005845 | 21.386 | No |
| rs1227066 | 10 | 73489704 | G/C | 0.046004 | 0.008973 | -0.029748 | 0.018323 | -0.061067 | 0.016954 | -0.000260 | 0.002422 | -0.001481 | 0.004849 | 0.002637 | 0.004498 | 26.285 | No |
| rs73201038 | 12 | 114015641 | T/C | 0.055654 | 0.011699 | -0.030456 | 0.024172 | -0.063437 | 0.022598 | -0.001223 | 0.003198 | -0.001485 | 0.006414 | 0.007003 | 0.005884 | 22.631 | No |
| rs9616016 | 22 | 46883806 | G/C | 0.051240 | 0.010743 | -0.073042 | 0.021999 | -0.029073 | 0.020576 | -0.001491 | 0.002906 | -0.006600 | 0.005904 | 0.009275 | 0.005421 | 22.749 | No |

**Table S335:** Ever used cannabis → Educational attainment (4 SNPs, 0 at the stricter selection threshold)

| | | | | Exposure | | | | | | Outcome | | | | | | | |
|---|---|---|---|---|---|---|---|---|---|---|---|---|---|---|---|---|---|
| SNP | Chr | Position (bp) | EA/OA | $\hat{\gamma}_o$ | SE | $\hat{\gamma}_f$ | SE | $\hat{\gamma}_m$ | SE | $\hat{\beta}_o$ | SE | $\hat{\beta}_f$ | SE | $\hat{\beta}_m$ | SE | $F$ | Strict |
| rs75839271 | 4 | 125950400 | A/G | 0.054130 | 0.011705 | -0.060446 | 0.023335 | -0.039641 | 0.021998 | 0.001668 | 0.015755 | -0.031971 | 0.031107 | 0.018235 | 0.029128 | 21.386 | No |
| rs1227066 | 10 | 73489704 | G/C | 0.046004 | 0.008973 | -0.029748 | 0.018323 | -0.061067 | 0.016954 | 0.016509 | 0.011924 | -0.024905 | 0.023931 | -0.017658 | 0.022321 | 26.285 | No |
| rs73201038 | 12 | 114015641 | T/C | 0.055654 | 0.011699 | -0.030456 | 0.024172 | -0.063437 | 0.022598 | -0.000052 | 0.015762 | 0.039289 | 0.031706 | -0.058495 | 0.029236 | 22.631 | No |
| rs9616016 | 22 | 46883806 | G/C | 0.051240 | 0.010743 | -0.073042 | 0.021999 | -0.029073 | 0.020576 | -0.008811 | 0.014364 | 0.027757 | 0.029125 | -0.005206 | 0.026865 | 22.749 | No |

**Table S336:** Ever used cannabis → Ever smoked (4 SNPs, 0 at the stricter selection threshold)

| | | | | Exposure | | | | | | Outcome | | | | | | | |
|---|---|---|---|---|---|---|---|---|---|---|---|---|---|---|---|---|---|
| SNP | Chr | Position (bp) | EA/OA | $\hat{\gamma}_o$ | SE | $\hat{\gamma}_f$ | SE | $\hat{\gamma}_m$ | SE | $\hat{\beta}_o$ | SE | $\hat{\beta}_f$ | SE | $\hat{\beta}_m$ | SE | $F$ | Strict |
| rs75839271 | 4 | 125950400 | A/G | 0.054130 | 0.011705 | -0.060446 | 0.023335 | -0.039641 | 0.021998 | 0.004516 | 0.008446 | 0.007825 | 0.016962 | -0.011157 | 0.015823 | 21.386 | No |
| rs1227066 | 10 | 73489704 | G/C | 0.046004 | 0.008973 | -0.029748 | 0.018323 | -0.061067 | 0.016954 | 0.009760 | 0.006418 | -0.013453 | 0.013027 | -0.003023 | 0.012112 | 26.285 | No |
| rs73201038 | 12 | 114015641 | T/C | 0.055654 | 0.011699 | -0.030456 | 0.024172 | -0.063437 | 0.022598 | 0.014766 | 0.008461 | -0.004196 | 0.017242 | -0.015203 | 0.015861 | 22.631 | No |
| rs9616016 | 22 | 46883806 | G/C | 0.051240 | 0.010743 | -0.073042 | 0.021999 | -0.029073 | 0.020576 | -0.001385 | 0.007699 | -0.007584 | 0.015819 | 0.004163 | 0.014579 | 22.749 | No |

**Table S337:** Ever used cannabis $\rightarrow$ $FEV_1$ (4 SNPs, 0 at the stricter selection threshold)

| | | | | Exposure | | | | | | Outcome | | | | | | | |
|---|---|---|---|---|---|---|---|---|---|---|---|---|---|---|---|---|---|
| SNP | Chr | Position (bp) | EA/OA | $\hat{\gamma}_o$ | SE | $\hat{\gamma}_f$ | SE | $\hat{\gamma}_m$ | SE | $\hat{\beta}_o$ | SE | $\hat{\beta}_f$ | SE | $\hat{\beta}_m$ | SE | $F$ | Strict |
| rs75839271 | 4 | 125950400 | A/G | 0.054130 | 0.011705 | -0.060446 | 0.023335 | -0.039641 | 0.021998 | -0.002980 | 0.015938 | 0.001378 | 0.031671 | 0.012341 | 0.029389 | 21.386 | No |
| rs1227066 | 10 | 73489704 | G/C | 0.046004 | 0.008973 | -0.029748 | 0.018323 | -0.061067 | 0.016954 | -0.008514 | 0.012132 | -0.005186 | 0.024451 | 0.031539 | 0.022715 | 26.285 | No |
| rs73201038 | 12 | 114015641 | T/C | 0.055654 | 0.011699 | -0.030456 | 0.024172 | -0.063437 | 0.022598 | 0.005613 | 0.015974 | 0.025075 | 0.032200 | -0.040666 | 0.029493 | 22.631 | No |
| rs9616016 | 22 | 46883806 | G/C | 0.051240 | 0.010743 | -0.073042 | 0.021999 | -0.029073 | 0.020576 | 0.007492 | 0.014534 | -0.049714 | 0.029668 | 0.032069 | 0.027343 | 22.749 | No |

**Table S338:** Ever used cannabis $\rightarrow$ Hay fever (4 SNPs, 0 at the stricter selection threshold)

| | | | | Exposure | | | | | | Outcome | | | | | | | |
|---|---|---|---|---|---|---|---|---|---|---|---|---|---|---|---|---|---|
| SNP | Chr | Position (bp) | EA/OA | $\hat{\gamma}_o$ | SE | $\hat{\gamma}_f$ | SE | $\hat{\gamma}_m$ | SE | $\hat{\beta}_o$ | SE | $\hat{\beta}_f$ | SE | $\hat{\beta}_m$ | SE | $F$ | Strict |
| rs75839271 | 4 | 125950400 | A/G | 0.054130 | 0.011705 | -0.060446 | 0.023335 | -0.039641 | 0.021998 | -0.012281 | 0.006965 | 0.019451 | 0.014032 | 0.000403 | 0.013133 | 21.386 | No |
| rs1227066 | 10 | 73489704 | G/C | 0.046004 | 0.008973 | -0.029748 | 0.018323 | -0.061067 | 0.016954 | 0.006085 | 0.005273 | 0.003262 | 0.010734 | -0.018947 | 0.010022 | 26.285 | No |
| rs73201038 | 12 | 114015641 | T/C | 0.055654 | 0.011699 | -0.030456 | 0.024172 | -0.063437 | 0.022598 | -0.000013 | 0.006968 | -0.005413 | 0.014378 | 0.005317 | 0.013157 | 22.631 | No |
| rs9616016 | 22 | 46883806 | G/C | 0.051240 | 0.010743 | -0.073042 | 0.021999 | -0.029073 | 0.020576 | 0.002110 | 0.006331 | -0.021320 | 0.013146 | 0.015897 | 0.012123 | 22.749 | No |

**Table S339:** Ever used cannabis $\rightarrow$ HDL cholesterol (4 SNPs, 0 at the stricter selection threshold)

| | | | | Exposure | | | | | | Outcome | | | | | | | |
|---|---|---|---|---|---|---|---|---|---|---|---|---|---|---|---|---|---|
| SNP | Chr | Position (bp) | EA/OA | $\hat{\gamma}_o$ | SE | $\hat{\gamma}_f$ | SE | $\hat{\gamma}_m$ | SE | $\hat{\beta}_o$ | SE | $\hat{\beta}_f$ | SE | $\hat{\beta}_m$ | SE | $F$ | Strict |
| rs75839271 | 4 | 125950400 | A/G | 0.054130 | 0.011705 | -0.060446 | 0.023335 | -0.039641 | 0.021998 | -0.004165 | 0.018079 | -0.024348 | 0.035896 | 0.037102 | 0.033475 | 21.386 | No |
| rs1227066 | 10 | 73489704 | G/C | 0.046004 | 0.008973 | -0.029748 | 0.018323 | -0.061067 | 0.016954 | 0.013547 | 0.013636 | 0.000863 | 0.027633 | -0.025223 | 0.025868 | 26.285 | No |
| rs73201038 | 12 | 114015641 | T/C | 0.055654 | 0.011699 | -0.030456 | 0.024172 | -0.063437 | 0.022598 | -0.012975 | 0.018057 | 0.075418 | 0.036741 | -0.069950 | 0.033778 | 22.631 | No |
| rs9616016 | 22 | 46883806 | G/C | 0.051240 | 0.010743 | -0.073042 | 0.021999 | -0.029073 | 0.020576 | -0.014285 | 0.016446 | -0.016738 | 0.033725 | 0.032260 | 0.031136 | 22.749 | No |

**Table S340:** Ever used cannabis $\rightarrow$ Height (4 SNPs, 0 at the stricter selection threshold)

| | | | | Exposure | | | | | | Outcome | | | | | | | |
|---|---|---|---|---|---|---|---|---|---|---|---|---|---|---|---|---|---|
| SNP | Chr | Position (bp) | EA/OA | $\hat{\gamma}_o$ | SE | $\hat{\gamma}_f$ | SE | $\hat{\gamma}_m$ | SE | $\hat{\beta}_o$ | SE | $\hat{\beta}_f$ | SE | $\hat{\beta}_m$ | SE | $F$ | Strict |
| rs75839271 | 4 | 125950400 | A/G | 0.054130 | 0.011705 | -0.060446 | 0.023335 | -0.039641 | 0.021998 | 0.008316 | 0.014205 | -0.005732 | 0.027813 | -0.008659 | 0.026138 | 21.386 | No |
| rs1227066 | 10 | 73489704 | G/C | 0.046004 | 0.008973 | -0.029748 | 0.018323 | -0.061067 | 0.016954 | 0.004219 | 0.010767 | -0.019492 | 0.021402 | 0.010150 | 0.019985 | 26.285 | No |
| rs73201038 | 12 | 114015641 | T/C | 0.055654 | 0.011699 | -0.030456 | 0.024172 | -0.063437 | 0.022598 | -0.002418 | 0.014214 | -0.061765 | 0.028385 | 0.054058 | 0.026280 | 22.631 | No |
| rs9616016 | 22 | 46883806 | G/C | 0.051240 | 0.010743 | -0.073042 | 0.021999 | -0.029073 | 0.020576 | -0.009254 | 0.012969 | 0.015121 | 0.026032 | 0.000479 | 0.024069 | 22.749 | No |

**Table S341:** Ever used cannabis → Hourly income (4 SNPs, 0 at the stricter selection threshold)

| | | | | Exposure | | | | | | Outcome | | | | | | | |
|---|---|---|---|---|---|---|---|---|---|---|---|---|---|---|---|---|---|
| SNP | Chr | Position (bp) | EA/OA | $\hat{\gamma}_o$ | SE | $\hat{\gamma}_f$ | SE | $\hat{\gamma}_m$ | SE | $\hat{\beta}_o$ | SE | $\hat{\beta}_f$ | SE | $\hat{\beta}_m$ | SE | $F$ | Strict |
| rs75839271 | 4 | 125950400 | A/G | 0.054130 | 0.011705 | -0.060446 | 0.023335 | -0.039641 | 0.021998 | -0.036819 | 0.020785 | 0.026847 | 0.037759 | 0.037747 | 0.034920 | 21.386 | No |
| rs1227066 | 10 | 73489704 | G/C | 0.046004 | 0.008973 | -0.029748 | 0.018323 | -0.061067 | 0.016954 | -0.008659 | 0.015640 | 0.003430 | 0.029014 | 0.011100 | 0.026774 | 26.285 | No |
| rs73201038 | 12 | 114015641 | T/C | 0.055654 | 0.011699 | -0.030456 | 0.024172 | -0.063437 | 0.022598 | -0.010216 | 0.020586 | 0.021787 | 0.038321 | -0.019499 | 0.034847 | 22.631 | No |
| rs9616016 | 22 | 46883806 | G/C | 0.051240 | 0.010743 | -0.073042 | 0.021999 | -0.029073 | 0.020576 | 0.012597 | 0.018745 | -0.003657 | 0.035382 | -0.022641 | 0.032109 | 22.749 | No |

**Table S342:** Ever used cannabis → Household income (4 SNPs, 0 at the stricter selection threshold)

| | | | | Exposure | | | | | | Outcome | | | | | | | |
|---|---|---|---|---|---|---|---|---|---|---|---|---|---|---|---|---|---|
| SNP | Chr | Position (bp) | EA/OA | $\hat{\gamma}_o$ | SE | $\hat{\gamma}_f$ | SE | $\hat{\gamma}_m$ | SE | $\hat{\beta}_o$ | SE | $\hat{\beta}_f$ | SE | $\hat{\beta}_m$ | SE | $F$ | Strict |
| rs75839271 | 4 | 125950400 | A/G | 0.054130 | 0.011705 | -0.060446 | 0.023335 | -0.039641 | 0.021998 | -0.012209 | 0.016855 | 0.004233 | 0.033251 | 0.016638 | 0.030855 | 21.386 | No |
| rs1227066 | 10 | 73489704 | G/C | 0.046004 | 0.008973 | -0.029748 | 0.018323 | -0.061067 | 0.016954 | -0.015825 | 0.012830 | -0.009447 | 0.025445 | 0.038508 | 0.023556 | 26.285 | No |
| rs73201038 | 12 | 114015641 | T/C | 0.055654 | 0.011699 | -0.030456 | 0.024172 | -0.063437 | 0.022598 | 0.004910 | 0.016878 | -0.015690 | 0.033440 | -0.009687 | 0.030787 | 22.631 | No |
| rs9616016 | 22 | 46883806 | G/C | 0.051240 | 0.010743 | -0.073042 | 0.021999 | -0.029073 | 0.020576 | -0.014283 | 0.015341 | 0.037145 | 0.030689 | -0.006797 | 0.028226 | 22.749 | No |

**Table S343:** Ever used cannabis → Migraine (4 SNPs, 0 at the stricter selection threshold)

| | | | | Exposure | | | | | | Outcome | | | | | | | |
|---|---|---|---|---|---|---|---|---|---|---|---|---|---|---|---|---|---|
| SNP | Chr | Position (bp) | EA/OA | $\hat{\gamma}_o$ | SE | $\hat{\gamma}_f$ | SE | $\hat{\gamma}_m$ | SE | $\hat{\beta}_o$ | SE | $\hat{\beta}_f$ | SE | $\hat{\beta}_m$ | SE | $F$ | Strict |
| rs75839271 | 4 | 125950400 | A/G | 0.054130 | 0.011705 | -0.060446 | 0.023335 | -0.039641 | 0.021998 | -0.008054 | 0.005510 | 0.007742 | 0.010900 | 0.005138 | 0.010133 | 21.386 | No |
| rs1227066 | 10 | 73489704 | G/C | 0.046004 | 0.008973 | -0.029748 | 0.018323 | -0.061067 | 0.016954 | -0.001810 | 0.004171 | -0.001208 | 0.008366 | 0.008836 | 0.007769 | 26.285 | No |
| rs73201038 | 12 | 114015641 | T/C | 0.055654 | 0.011699 | -0.030456 | 0.024172 | -0.063437 | 0.022598 | 0.000214 | 0.005505 | 0.010401 | 0.011104 | -0.008405 | 0.010172 | 22.631 | No |
| rs9616016 | 22 | 46883806 | G/C | 0.051240 | 0.010743 | -0.073042 | 0.021999 | -0.029073 | 0.020576 | -0.000063 | 0.005015 | -0.003132 | 0.010187 | -0.001199 | 0.009378 | 22.749 | No |

**Table S344:** Ever used cannabis → Morningness (4 SNPs, 0 at the stricter selection threshold)

| | | | | Exposure | | | | | | Outcome | | | | | | | |
|---|---|---|---|---|---|---|---|---|---|---|---|---|---|---|---|---|---|
| SNP | Chr | Position (bp) | EA/OA | $\hat{\gamma}_o$ | SE | $\hat{\gamma}_f$ | SE | $\hat{\gamma}_m$ | SE | $\hat{\beta}_o$ | SE | $\hat{\beta}_f$ | SE | $\hat{\beta}_m$ | SE | $F$ | Strict |
| rs75839271 | 4 | 125950400 | A/G | 0.054130 | 0.011705 | -0.060446 | 0.023335 | -0.039641 | 0.021998 | -0.017127 | 0.017298 | 0.034403 | 0.034408 | 0.017255 | 0.032081 | 21.386 | No |
| rs1227066 | 10 | 73489704 | G/C | 0.046004 | 0.008973 | -0.029748 | 0.018323 | -0.061067 | 0.016954 | -0.001276 | 0.013148 | 0.026550 | 0.026412 | -0.030515 | 0.024537 | 26.285 | No |
| rs73201038 | 12 | 114015641 | T/C | 0.055654 | 0.011699 | -0.030456 | 0.024172 | -0.063437 | 0.022598 | -0.016571 | 0.017336 | 0.015826 | 0.035018 | -0.004146 | 0.032187 | 22.631 | No |
| rs9616016 | 22 | 46883806 | G/C | 0.051240 | 0.010743 | -0.073042 | 0.021999 | -0.029073 | 0.020576 | 0.028947 | 0.015763 | -0.046859 | 0.032077 | -0.018852 | 0.029517 | 22.749 | No |

**Table S345:** Ever used cannabis $\rightarrow$ Myopia (4 SNPs, 0 at the stricter selection threshold)

| | | | | Exposure | | | | | | Outcome | | | | | | | |
|---|---|---|---|---|---|---|---|---|---|---|---|---|---|---|---|---|---|
| SNP | Chr | Position (bp) | EA/OA | $\hat{\gamma}_o$ | SE | $\hat{\gamma}_f$ | SE | $\hat{\gamma}_m$ | SE | $\hat{\beta}_o$ | SE | $\hat{\beta}_f$ | SE | $\hat{\beta}_m$ | SE | $F$ | Strict |
| rs75839271 | 4 | 125950400 | A/G | 0.054130 | 0.011705 | -0.060446 | 0.023335 | -0.039641 | 0.021998 | -0.025119 | 0.012977 | 0.043817 | 0.022919 | 0.003590 | 0.020939 | 21.386 | No |
| rs1227066 | 10 | 73489704 | G/C | 0.046004 | 0.008973 | -0.029748 | 0.018323 | -0.061067 | 0.016954 | 0.001916 | 0.009745 | -0.001657 | 0.017172 | -0.004625 | 0.015731 | 26.285 | No |
| rs73201038 | 12 | 114015641 | T/C | 0.055654 | 0.011699 | -0.030456 | 0.024172 | -0.063437 | 0.022598 | -0.003958 | 0.012875 | 0.019154 | 0.023195 | -0.011945 | 0.020938 | 22.631 | No |
| rs9616016 | 22 | 46883806 | G/C | 0.051240 | 0.010743 | -0.073042 | 0.021999 | -0.029073 | 0.020576 | -0.010289 | 0.011668 | 0.033749 | 0.020989 | -0.013763 | 0.018980 | 22.749 | No |

**Table S346:** Ever used cannabis $\rightarrow$ Neuroticism (4 SNPs, 0 at the stricter selection threshold)

| | | | | Exposure | | | | | | Outcome | | | | | | | |
|---|---|---|---|---|---|---|---|---|---|---|---|---|---|---|---|---|---|
| SNP | Chr | Position (bp) | EA/OA | $\hat{\gamma}_o$ | SE | $\hat{\gamma}_f$ | SE | $\hat{\gamma}_m$ | SE | $\hat{\beta}_o$ | SE | $\hat{\beta}_f$ | SE | $\hat{\beta}_m$ | SE | $F$ | Strict |
| rs75839271 | 4 | 125950400 | A/G | 0.054130 | 0.011705 | -0.060446 | 0.023335 | -0.039641 | 0.021998 | 0.048719 | 0.019046 | -0.077122 | 0.037725 | -0.024658 | 0.035114 | 21.386 | No |
| rs1227066 | 10 | 73489704 | G/C | 0.046004 | 0.008973 | -0.029748 | 0.018323 | -0.061067 | 0.016954 | 0.014776 | 0.014549 | -0.003602 | 0.028803 | -0.027164 | 0.026702 | 26.285 | No |
| rs73201038 | 12 | 114015641 | T/C | 0.055654 | 0.011699 | -0.030456 | 0.024172 | -0.063437 | 0.022598 | -0.019819 | 0.019073 | -0.007639 | 0.038019 | 0.036601 | 0.034999 | 22.631 | No |
| rs9616016 | 22 | 46883806 | G/C | 0.051240 | 0.010743 | -0.073042 | 0.021999 | -0.029073 | 0.020576 | -0.029876 | 0.017310 | 0.000611 | 0.034837 | 0.047061 | 0.031998 | 22.749 | No |

**Table S347:** Ever used cannabis $\rightarrow$ Non-HDL cholesterol (4 SNPs, 0 at the stricter selection threshold)

| | | | | Exposure | | | | | | Outcome | | | | | | | |
|---|---|---|---|---|---|---|---|---|---|---|---|---|---|---|---|---|---|
| SNP | Chr | Position (bp) | EA/OA | $\hat{\gamma}_o$ | SE | $\hat{\gamma}_f$ | SE | $\hat{\gamma}_m$ | SE | $\hat{\beta}_o$ | SE | $\hat{\beta}_f$ | SE | $\hat{\beta}_m$ | SE | $F$ | Strict |
| rs75839271 | 4 | 125950400 | A/G | 0.054130 | 0.011705 | -0.060446 | 0.023335 | -0.039641 | 0.021998 | -0.013796 | 0.017505 | 0.019297 | 0.034933 | 0.005803 | 0.032570 | 21.386 | No |
| rs1227066 | 10 | 73489704 | G/C | 0.046004 | 0.008973 | -0.029748 | 0.018323 | -0.061067 | 0.016954 | -0.004221 | 0.013232 | -0.005322 | 0.026752 | 0.014928 | 0.024913 | 26.285 | No |
| rs73201038 | 12 | 114015641 | T/C | 0.055654 | 0.011699 | -0.030456 | 0.024172 | -0.063437 | 0.022598 | -0.017411 | 0.017454 | 0.026431 | 0.035439 | 0.008424 | 0.032577 | 22.631 | No |
| rs9616016 | 22 | 46883806 | G/C | 0.051240 | 0.010743 | -0.073042 | 0.021999 | -0.029073 | 0.020576 | -0.006205 | 0.015951 | 0.038670 | 0.032762 | -0.022071 | 0.030189 | 22.749 | No |

**Table S348:** Ever used cannabis $\rightarrow$ Number of children (4 SNPs, 0 at the stricter selection threshold)

| | | | | Exposure | | | | | | Outcome | | | | | | | |
|---|---|---|---|---|---|---|---|---|---|---|---|---|---|---|---|---|---|
| SNP | Chr | Position (bp) | EA/OA | $\hat{\gamma}_o$ | SE | $\hat{\gamma}_f$ | SE | $\hat{\gamma}_m$ | SE | $\hat{\beta}_o$ | SE | $\hat{\beta}_f$ | SE | $\hat{\beta}_m$ | SE | $F$ | Strict |
| rs75839271 | 4 | 125950400 | A/G | 0.054130 | 0.011705 | -0.060446 | 0.023335 | -0.039641 | 0.021998 | 0.019618 | 0.017141 | -0.017838 | 0.034115 | -0.027998 | 0.031817 | 21.386 | No |
| rs1227066 | 10 | 73489704 | G/C | 0.046004 | 0.008973 | -0.029748 | 0.018323 | -0.061067 | 0.016954 | -0.037023 | 0.013015 | 0.074448 | 0.026171 | -0.004079 | 0.024315 | 26.285 | No |
| rs73201038 | 12 | 114015641 | T/C | 0.055654 | 0.011699 | -0.030456 | 0.024172 | -0.063437 | 0.022598 | -0.018267 | 0.017170 | 0.014942 | 0.034697 | 0.022706 | 0.031879 | 22.631 | No |
| rs9616016 | 22 | 46883806 | G/C | 0.051240 | 0.010743 | -0.073042 | 0.021999 | -0.029073 | 0.020576 | 0.018412 | 0.015610 | -0.016783 | 0.031799 | -0.014289 | 0.029270 | 22.749 | No |

**Table S349:** Ever used cannabis $\rightarrow$ Self-rated health (4 SNPs, 0 at the stricter selection threshold)

| | | | | Exposure | | | | | | Outcome | | | | | | | |
|---|---|---|---|---|---|---|---|---|---|---|---|---|---|---|---|---|---|
| SNP | Chr | Position (bp) | EA/OA | $\hat{\gamma}_o$ | SE | $\hat{\gamma}_f$ | SE | $\hat{\gamma}_m$ | SE | $\hat{\beta}_o$ | SE | $\hat{\beta}_f$ | SE | $\hat{\beta}_m$ | SE | $F$ | Strict |
| rs75839271 | 4 | 125950400 | A/G | 0.054130 | 0.011705 | -0.060446 | 0.023335 | -0.039641 | 0.021998 | -0.022883 | 0.017200 | 0.049255 | 0.034174 | -0.014580 | 0.031872 | 21.386 | No |
| rs1227066 | 10 | 73489704 | G/C | 0.046004 | 0.008973 | -0.029748 | 0.018323 | -0.061067 | 0.016954 | -0.001121 | 0.013071 | -0.030819 | 0.026242 | 0.034367 | 0.024402 | 26.285 | No |
| rs73201038 | 12 | 114015641 | T/C | 0.055654 | 0.011699 | -0.030456 | 0.024172 | -0.063437 | 0.022598 | 0.007923 | 0.017227 | -0.002313 | 0.034776 | -0.025992 | 0.031962 | 22.631 | No |
| rs9616016 | 22 | 46883806 | G/C | 0.051240 | 0.010743 | -0.073042 | 0.021999 | -0.029073 | 0.020576 | 0.002807 | 0.015686 | 0.009998 | 0.031904 | -0.016404 | 0.029363 | 22.749 | No |

**Table S350:** Ever used cannabis $\rightarrow$ Subjective well-being (4 SNPs, 0 at the stricter selection threshold)

| | | | | Exposure | | | | | | Outcome | | | | | | | |
|---|---|---|---|---|---|---|---|---|---|---|---|---|---|---|---|---|---|
| SNP | Chr | Position (bp) | EA/OA | $\hat{\gamma}_o$ | SE | $\hat{\gamma}_f$ | SE | $\hat{\gamma}_m$ | SE | $\hat{\beta}_o$ | SE | $\hat{\beta}_f$ | SE | $\hat{\beta}_m$ | SE | $F$ | Strict |
| rs75839271 | 4 | 125950400 | A/G | 0.054130 | 0.011705 | -0.060446 | 0.023335 | -0.039641 | 0.021998 | -0.046075 | 0.028056 | 0.104367 | 0.054624 | -0.004351 | 0.051435 | 21.386 | No |
| rs1227066 | 10 | 73489704 | G/C | 0.046004 | 0.008973 | -0.029748 | 0.018323 | -0.061067 | 0.016954 | 0.005055 | 0.021003 | -0.047362 | 0.041428 | 0.029289 | 0.039002 | 26.285 | No |
| rs73201038 | 12 | 114015641 | T/C | 0.055654 | 0.011699 | -0.030456 | 0.024172 | -0.063437 | 0.022598 | 0.014255 | 0.027630 | -0.021293 | 0.056436 | -0.035185 | 0.052980 | 22.631 | No |
| rs9616016 | 22 | 46883806 | G/C | 0.051240 | 0.010743 | -0.073042 | 0.021999 | -0.029073 | 0.020576 | 0.018671 | 0.025093 | 0.127229 | 0.049980 | -0.148046 | 0.046774 | 22.749 | No |

**Table S351:** Ever used cannabis $\rightarrow$ Systolic blood pressure (4 SNPs, 0 at the stricter selection threshold)

| | | | | Exposure | | | | | | Outcome | | | | | | | |
|---|---|---|---|---|---|---|---|---|---|---|---|---|---|---|---|---|---|
| SNP | Chr | Position (bp) | EA/OA | $\hat{\gamma}_o$ | SE | $\hat{\gamma}_f$ | SE | $\hat{\gamma}_m$ | SE | $\hat{\beta}_o$ | SE | $\hat{\beta}_f$ | SE | $\hat{\beta}_m$ | SE | $F$ | Strict |
| rs75839271 | 4 | 125950400 | A/G | 0.054130 | 0.011705 | -0.060446 | 0.023335 | -0.039641 | 0.021998 | 0.012793 | 0.017203 | -0.035189 | 0.034341 | 0.008457 | 0.032067 | 21.386 | No |
| rs1227066 | 10 | 73489704 | G/C | 0.046004 | 0.008973 | -0.029748 | 0.018323 | -0.061067 | 0.016954 | 0.003127 | 0.013036 | -0.009558 | 0.026371 | 0.001512 | 0.024550 | 26.285 | No |
| rs73201038 | 12 | 114015641 | T/C | 0.055654 | 0.011699 | -0.030456 | 0.024172 | -0.063437 | 0.022598 | -0.012704 | 0.017209 | -0.014296 | 0.034974 | 0.040728 | 0.032131 | 22.631 | No |
| rs9616016 | 22 | 46883806 | G/C | 0.051240 | 0.010743 | -0.073042 | 0.021999 | -0.029073 | 0.020576 | -0.015178 | 0.015665 | -0.000831 | 0.032156 | 0.030612 | 0.029644 | 22.749 | No |

### $\textbf{FEV}_1$

**Table S352:** $\text{FEV}_1 \rightarrow$ Age at first birth (13 SNPs, 2 at the stricter selection threshold)

| | | | | Exposure | | | | | | Outcome | | | | | | | |
|---|---|---|---|---|---|---|---|---|---|---|---|---|---|---|---|---|---|
| SNP | Chr | Position (bp) | EA/OA | $\hat{\gamma}_o$ | SE | $\hat{\gamma}_f$ | SE | $\hat{\gamma}_m$ | SE | $\hat{\beta}_o$ | SE | $\hat{\beta}_f$ | SE | $\hat{\beta}_m$ | SE | $F$ | Strict |
| rs7551672 | 1 | 237262184 | A/G | 0.089661 | 0.018755 | -0.128072 | 0.037181 | -0.040828 | 0.035211 | 0.024585 | 0.031067 | 0.114954 | 0.064982 | -0.149816 | 0.061549 | 22.855 | No |
| rs6546702 | 2 | 71743640 | C/T | -0.052493 | 0.011286 | 0.078685 | 0.022744 | 0.026947 | 0.020535 | 0.010707 | 0.018579 | -0.073919 | 0.039570 | 0.038696 | 0.035851 | 21.633 | No |
| rs79262587 | 2 | 163230011 | C/T | 0.207652 | 0.044659 | -0.103347 | 0.089282 | -0.289636 | 0.086646 | -0.000964 | 0.073262 | 0.135772 | 0.151487 | -0.083434 | 0.143400 | 21.620 | No |
| rs56748382 | 3 | 178813303 | A/G | -0.083477 | 0.017399 | 0.070332 | 0.036397 | 0.079683 | 0.034033 | -0.034355 | 0.028758 | -0.067342 | 0.063566 | 0.106239 | 0.059623 | 23.019 | No |
| rs72671870 | 4 | 106659345 | A/C | 0.107183 | 0.018458 | 0.003814 | 0.036679 | -0.099373 | 0.033911 | 0.006824 | 0.030976 | -0.170546 | 0.064227 | 0.145880 | 0.057741 | 33.720 | Yes |
| rs9273873 | 6 | 32629650 | C/T | -0.060706 | 0.010963 | 0.043742 | 0.021959 | 0.020026 | 0.020077 | -0.018086 | 0.018187 | 0.050939 | 0.037981 | -0.010703 | 0.035023 | 30.662 | Yes |
| rs9376478 | 6 | 140204777 | A/G | -0.052314 | 0.011362 | 0.059586 | 0.022874 | 0.010241 | 0.021034 | 0.007726 | 0.018887 | 0.047221 | 0.039527 | -0.051998 | 0.036244 | 21.200 | No |
| rs17352471 | 7 | 75233647 | A/C | 0.060834 | 0.011453 | -0.035664 | 0.022463 | -0.076533 | 0.020999 | 0.011788 | 0.019031 | -0.010705 | 0.039109 | -0.015815 | 0.036535 | 28.213 | No |
| rs74149419 | 10 | 77044113 | C/G | -0.046960 | 0.009789 | 0.047704 | 0.019647 | 0.037213 | 0.018444 | 0.001982 | 0.016235 | -0.009516 | 0.033829 | 0.002371 | 0.031974 | 23.013 | No |
| rs2256413 | 10 | 78315334 | G/A | -0.049944 | 0.009348 | 0.045087 | 0.018763 | 0.005541 | 0.017296 | -0.019743 | 0.015496 | 0.046584 | 0.031880 | 0.006269 | 0.029403 | 28.545 | No |
| rs11606755 | 11 | 6295865 | C/T | 0.060151 | 0.013058 | -0.047980 | 0.025854 | -0.064892 | 0.023745 | -0.016637 | 0.021614 | -0.018202 | 0.045017 | 0.044580 | 0.041439 | 21.219 | No |
| rs117243820 | 13 | 43422758 | C/T | 0.165551 | 0.035247 | -0.106840 | 0.074993 | -0.219718 | 0.070704 | 0.036096 | 0.057306 | 0.031608 | 0.134723 | -0.107527 | 0.121234 | 22.061 | No |
| rs1470123 | 15 | 66990133 | G/C | 0.046288 | 0.009798 | -0.039530 | 0.019730 | -0.047979 | 0.017855 | -0.009624 | 0.016369 | 0.028593 | 0.034191 | -0.016314 | 0.030940 | 22.318 | No |

**Table S353:** $\text{FEV}_1 \rightarrow$ Age at menarche (13 SNPs, 2 at the stricter selection threshold)

| | | | | Exposure | | | | | | Outcome | | | | | | | |
|---|---|---|---|---|---|---|---|---|---|---|---|---|---|---|---|---|---|
| SNP | Chr | Position (bp) | EA/OA | $\hat{\gamma}_o$ | SE | $\hat{\gamma}_f$ | SE | $\hat{\gamma}_m$ | SE | $\hat{\beta}_o$ | SE | $\hat{\beta}_f$ | SE | $\hat{\beta}_m$ | SE | $F$ | Strict |
| rs7551672 | 1 | 237262184 | A/G | 0.089661 | 0.018755 | -0.128072 | 0.037181 | -0.040828 | 0.035211 | -0.002796 | 0.026831 | 0.042115 | 0.053072 | -0.037079 | 0.050184 | 22.855 | No |
| rs6546702 | 2 | 71743640 | C/T | -0.052493 | 0.011286 | 0.078685 | 0.022744 | 0.026947 | 0.020535 | -0.000503 | 0.016002 | -0.023079 | 0.032122 | 0.009159 | 0.028847 | 21.633 | No |
| rs79262587 | 2 | 163230011 | C/T | 0.207652 | 0.044659 | -0.103347 | 0.089282 | -0.289636 | 0.086646 | 0.040053 | 0.061968 | 0.003071 | 0.125987 | -0.055197 | 0.122014 | 21.620 | No |
| rs56748382 | 3 | 178813303 | A/G | -0.083477 | 0.017399 | 0.070332 | 0.036397 | 0.079683 | 0.034033 | -0.019687 | 0.024846 | -0.020775 | 0.051275 | 0.040507 | 0.048333 | 23.019 | No |
| rs72671870 | 4 | 106659345 | A/C | 0.107183 | 0.018458 | 0.003814 | 0.036679 | -0.099373 | 0.033911 | -0.027881 | 0.026278 | 0.048635 | 0.051554 | 0.015794 | 0.046872 | 33.720 | Yes |
| rs9273873 | 6 | 32629650 | C/T | -0.060706 | 0.010963 | 0.043742 | 0.021959 | 0.020026 | 0.020077 | -0.001431 | 0.015592 | 0.016402 | 0.030985 | -0.013114 | 0.028189 | 30.662 | Yes |
| rs9376478 | 6 | 140204777 | A/G | -0.052314 | 0.011362 | 0.059586 | 0.022874 | 0.010241 | 0.021034 | -0.001480 | 0.016231 | -0.016540 | 0.032411 | 0.011004 | 0.029664 | 21.200 | No |
| rs17352471 | 7 | 75233647 | A/C | 0.060834 | 0.011453 | -0.035664 | 0.022463 | -0.076533 | 0.020999 | -0.035931 | 0.016331 | 0.028106 | 0.031934 | 0.026287 | 0.029558 | 28.213 | No |
| rs74149419 | 10 | 77044113 | C/G | -0.046960 | 0.009789 | 0.047704 | 0.019647 | 0.037213 | 0.018444 | 0.026196 | 0.013890 | -0.021336 | 0.027503 | -0.022907 | 0.025659 | 23.013 | No |
| rs2256413 | 10 | 78315334 | G/A | -0.049944 | 0.009348 | 0.045087 | 0.018763 | 0.005541 | 0.017296 | 0.016614 | 0.013322 | -0.019013 | 0.026358 | -0.005295 | 0.024194 | 28.545 | No |
| rs11606755 | 11 | 6295865 | C/T | 0.060151 | 0.013058 | -0.047980 | 0.025854 | -0.064892 | 0.023745 | -0.016787 | 0.018553 | -0.024754 | 0.036532 | 0.058931 | 0.033312 | 21.219 | No |
| rs117243820 | 13 | 43422758 | C/T | 0.165551 | 0.035247 | -0.106840 | 0.074993 | -0.219718 | 0.070704 | -0.090782 | 0.049342 | 0.048025 | 0.108090 | 0.096030 | 0.098097 | 22.061 | No |
| rs1470123 | 15 | 66990133 | G/C | 0.046288 | 0.009798 | -0.039530 | 0.019730 | -0.047979 | 0.017855 | -0.022289 | 0.013996 | -0.005125 | 0.027972 | 0.041986 | 0.025079 | 22.318 | No |

**Table S354:** $FEV_1 \rightarrow$ Asthma (13 SNPs, 2 at the stricter selection threshold)

| | | | | Exposure | | | | | | Outcome | | | | | | | |
|---|---|---|---|---|---|---|---|---|---|---|---|---|---|---|---|---|---|
| SNP | Chr | Position (bp) | EA/OA | $\hat{\gamma}_o$ | SE | $\hat{\gamma}_f$ | SE | $\hat{\gamma}_m$ | SE | $\hat{\beta}_o$ | SE | $\hat{\beta}_f$ | SE | $\hat{\beta}_m$ | SE | $F$ | Strict |
| rs7551672 | 1 | 237262184 | A/G | 0.089661 | 0.018755 | -0.128072 | 0.037181 | -0.040828 | 0.035211 | 0.001314 | 0.007524 | -0.010218 | 0.014969 | 0.008269 | 0.014148 | 22.855 | No |
| rs6546702 | 2 | 71743640 | C/T | -0.052493 | 0.011286 | 0.078685 | 0.022744 | 0.026947 | 0.020535 | 0.004421 | 0.004535 | -0.009628 | 0.009135 | 0.003362 | 0.008248 | 21.633 | No |
| rs79262587 | 2 | 163230011 | C/T | 0.207652 | 0.044659 | -0.103347 | 0.089282 | -0.289636 | 0.086646 | -0.034962 | 0.017619 | -0.012404 | 0.035527 | 0.060321 | 0.034563 | 21.620 | No |
| rs56748382 | 3 | 178813303 | A/G | -0.083477 | 0.017399 | 0.070332 | 0.036397 | 0.079683 | 0.034033 | 0.010927 | 0.006987 | -0.010505 | 0.014592 | -0.011413 | 0.013702 | 23.019 | No |
| rs72671870 | 4 | 106659345 | A/C | 0.107183 | 0.018458 | 0.003814 | 0.036679 | -0.099373 | 0.033911 | -0.007864 | 0.007414 | -0.005110 | 0.014665 | 0.007689 | 0.013599 | 33.720 | Yes |
| rs9273873 | 6 | 32629650 | C/T | -0.060706 | 0.010963 | 0.043742 | 0.021959 | 0.020026 | 0.020077 | 0.002529 | 0.004412 | 0.011849 | 0.008832 | 0.001200 | 0.008079 | 30.662 | Yes |
| rs9376478 | 6 | 140204777 | A/G | -0.052314 | 0.011362 | 0.059586 | 0.022874 | 0.010241 | 0.021034 | -0.006534 | 0.004573 | 0.007951 | 0.009217 | 0.005183 | 0.008472 | 21.200 | No |
| rs17352471 | 7 | 75233647 | A/C | 0.060834 | 0.011453 | -0.035664 | 0.022463 | -0.076533 | 0.020999 | 0.006158 | 0.004608 | -0.012370 | 0.009040 | 0.000236 | 0.008431 | 28.213 | No |
| rs74149419 | 10 | 77044113 | C/G | -0.046960 | 0.009789 | 0.047704 | 0.019647 | 0.037213 | 0.018444 | 0.003362 | 0.003933 | -0.003453 | 0.007887 | -0.006633 | 0.007400 | 23.013 | No |
| rs2256413 | 10 | 78315334 | G/A | -0.049944 | 0.009348 | 0.045087 | 0.018763 | 0.005541 | 0.017296 | 0.009467 | 0.003757 | -0.007933 | 0.007527 | -0.006349 | 0.006930 | 28.545 | No |
| rs11606755 | 11 | 6295865 | C/T | 0.060151 | 0.013058 | -0.047980 | 0.025854 | -0.064892 | 0.023745 | -0.005764 | 0.005247 | 0.005066 | 0.010415 | 0.003619 | 0.009561 | 21.219 | No |
| rs117243820 | 13 | 43422758 | C/T | 0.165551 | 0.035247 | -0.106840 | 0.074993 | -0.219718 | 0.070704 | -0.017699 | 0.014098 | 0.037324 | 0.030188 | -0.009219 | 0.028249 | 22.061 | No |
| rs1470123 | 15 | 66990133 | G/C | 0.046288 | 0.009798 | -0.039530 | 0.019730 | -0.047979 | 0.017855 | -0.004167 | 0.003953 | 0.005685 | 0.007947 | 0.001301 | 0.007183 | 22.318 | No |

**Table S355:** $FEV_1 \rightarrow$ BMI (13 SNPs, 2 at the stricter selection threshold)

| | | | | Exposure | | | | | | Outcome | | | | | | | |
|---|---|---|---|---|---|---|---|---|---|---|---|---|---|---|---|---|---|
| SNP | Chr | Position (bp) | EA/OA | $\hat{\gamma}_o$ | SE | $\hat{\gamma}_f$ | SE | $\hat{\gamma}_m$ | SE | $\hat{\beta}_o$ | SE | $\hat{\beta}_f$ | SE | $\hat{\beta}_m$ | SE | $F$ | Strict |
| rs7551672 | 1 | 237262184 | A/G | 0.089661 | 0.018755 | -0.128072 | 0.037181 | -0.040828 | 0.035211 | -0.011233 | 0.019539 | -0.026972 | 0.039146 | 0.042081 | 0.037125 | 22.855 | No |
| rs6546702 | 2 | 71743640 | C/T | -0.052493 | 0.011286 | 0.078685 | 0.022744 | 0.026947 | 0.020535 | 0.002809 | 0.011695 | 0.026670 | 0.023763 | -0.032521 | 0.021525 | 21.633 | No |
| rs79262587 | 2 | 163230011 | C/T | 0.207652 | 0.044659 | -0.103347 | 0.089282 | -0.289636 | 0.086646 | 0.016258 | 0.046030 | -0.019580 | 0.093236 | 0.015886 | 0.090827 | 21.620 | No |
| rs56748382 | 3 | 178813303 | A/G | -0.083477 | 0.017399 | 0.070332 | 0.036397 | 0.079683 | 0.034033 | -0.023117 | 0.018143 | 0.037547 | 0.038107 | 0.019966 | 0.035794 | 23.019 | No |
| rs72671870 | 4 | 106659345 | A/C | 0.107183 | 0.018458 | 0.003814 | 0.036679 | -0.099373 | 0.033911 | -0.003684 | 0.019245 | 0.051845 | 0.038424 | -0.042015 | 0.035655 | 33.720 | Yes |
| rs9273873 | 6 | 32629650 | C/T | -0.060706 | 0.010963 | 0.043742 | 0.021959 | 0.020026 | 0.020077 | 0.004095 | 0.011383 | -0.019367 | 0.023036 | 0.014198 | 0.021084 | 30.662 | Yes |
| rs9376478 | 6 | 140204777 | A/G | -0.052314 | 0.011362 | 0.059586 | 0.022874 | 0.010241 | 0.021034 | -0.009724 | 0.011803 | 0.016256 | 0.024034 | -0.005805 | 0.022159 | 21.200 | No |
| rs17352471 | 7 | 75233647 | A/C | 0.060834 | 0.011453 | -0.035664 | 0.022463 | -0.076533 | 0.020999 | 0.009100 | 0.011953 | 0.001318 | 0.023628 | -0.023767 | 0.022088 | 28.213 | No |
| rs74149419 | 10 | 77044113 | C/G | -0.046960 | 0.009789 | 0.047704 | 0.019647 | 0.037213 | 0.018444 | 0.000441 | 0.010226 | -0.002953 | 0.020637 | -0.000666 | 0.019397 | 23.013 | No |
| rs2256413 | 10 | 78315334 | G/A | -0.049944 | 0.009348 | 0.045087 | 0.018763 | 0.005541 | 0.017296 | -0.001562 | 0.009730 | -0.019761 | 0.019693 | 0.030699 | 0.018175 | 28.545 | No |
| rs11606755 | 11 | 6295865 | C/T | 0.060151 | 0.013058 | -0.047980 | 0.025854 | -0.064892 | 0.023745 | -0.008459 | 0.013565 | 0.003943 | 0.027217 | 0.000538 | 0.025040 | 21.219 | No |
| rs117243820 | 13 | 43422758 | C/T | 0.165551 | 0.035247 | -0.106840 | 0.074993 | -0.219718 | 0.070704 | 0.052797 | 0.036693 | 0.013959 | 0.078876 | -0.092983 | 0.073906 | 22.061 | No |
| rs1470123 | 15 | 66990133 | G/C | 0.046288 | 0.009798 | -0.039530 | 0.019730 | -0.047979 | 0.017855 | -0.004880 | 0.010163 | 0.007561 | 0.020667 | 0.005256 | 0.018733 | 22.318 | No |

**Table S356:** $FEV_1$ → Cigarettes per day (13 SNPs, 2 at the stricter selection threshold)

| | | | | Exposure | | | | | | Outcome | | | | | | | |
|---|---|---|---|---|---|---|---|---|---|---|---|---|---|---|---|---|---|
| SNP | Chr | Position (bp) | EA/OA | $\hat{\gamma}_o$ | SE | $\hat{\gamma}_f$ | SE | $\hat{\gamma}_m$ | SE | $\hat{\beta}_o$ | SE | $\hat{\beta}_f$ | SE | $\hat{\beta}_m$ | SE | $F$ | Strict |
| rs7551672 | 1 | 237262184 | A/G | 0.089661 | 0.018755 | -0.128072 | 0.037181 | -0.040828 | 0.035211 | 0.008182 | 0.037369 | -0.018121 | 0.078005 | 0.011075 | 0.075077 | 22.855 | No |
| rs6546702 | 2 | 71743640 | C/T | -0.052493 | 0.011286 | 0.078685 | 0.022744 | 0.026947 | 0.020535 | -0.057919 | 0.022062 | 0.028120 | 0.047364 | 0.096474 | 0.042867 | 21.633 | No |
| rs79262587 | 2 | 163230011 | C/T | 0.207652 | 0.044659 | -0.103347 | 0.089282 | -0.289636 | 0.086646 | -0.130448 | 0.086015 | -0.067051 | 0.201183 | 0.358841 | 0.187166 | 21.620 | No |
| rs56748382 | 3 | 178813303 | A/G | -0.083477 | 0.017399 | 0.070332 | 0.036397 | 0.079683 | 0.034033 | 0.005756 | 0.033224 | -0.031072 | 0.075505 | 0.008452 | 0.069345 | 23.019 | No |
| rs72671870 | 4 | 106659345 | A/C | 0.107183 | 0.018458 | 0.003814 | 0.036679 | -0.099373 | 0.033911 | -0.012243 | 0.035202 | -0.031407 | 0.074296 | 0.039878 | 0.067938 | 33.720 | Yes |
| rs9273873 | 6 | 32629650 | C/T | -0.060706 | 0.010963 | 0.043742 | 0.021959 | 0.020026 | 0.020077 | 0.022694 | 0.021480 | -0.027251 | 0.045178 | -0.015660 | 0.041422 | 30.662 | Yes |
| rs9376478 | 6 | 140204777 | A/G | -0.052314 | 0.011362 | 0.059586 | 0.022874 | 0.010241 | 0.021034 | -0.017172 | 0.022103 | -0.018742 | 0.047512 | 0.032469 | 0.044020 | 21.200 | No |
| rs17352471 | 7 | 75233647 | A/C | 0.060834 | 0.011453 | -0.035664 | 0.022463 | -0.076533 | 0.020999 | 0.022072 | 0.022195 | -0.098384 | 0.045690 | 0.034177 | 0.042312 | 28.213 | No |
| rs74149419 | 10 | 77044113 | C/G | -0.046960 | 0.009789 | 0.047704 | 0.019647 | 0.037213 | 0.018444 | 0.025587 | 0.019126 | -0.026009 | 0.040762 | -0.022159 | 0.038305 | 23.013 | No |
| rs2256413 | 10 | 78315334 | G/A | -0.049944 | 0.009348 | 0.045087 | 0.018763 | 0.005541 | 0.017296 | -0.011113 | 0.018277 | -0.011805 | 0.038446 | 0.034845 | 0.035802 | 28.545 | No |
| rs11606755 | 11 | 6295865 | C/T | 0.060151 | 0.013058 | -0.047980 | 0.025854 | -0.064892 | 0.023745 | 0.043452 | 0.025361 | -0.003316 | 0.054004 | -0.104232 | 0.049775 | 21.219 | No |
| rs117243820 | 13 | 43422758 | C/T | 0.165551 | 0.035247 | -0.106840 | 0.074993 | -0.219718 | 0.070704 | 0.040222 | 0.071842 | -0.107879 | 0.161655 | -0.019670 | 0.143872 | 22.061 | No |
| rs1470123 | 15 | 66990133 | G/C | 0.046288 | 0.009798 | -0.039530 | 0.019730 | -0.047979 | 0.017855 | 0.002921 | 0.019150 | 0.015703 | 0.040301 | -0.014895 | 0.036508 | 22.318 | No |

**Table S357:** $FEV_1$ → Cognitive performance (13 SNPs, 2 at the stricter selection threshold)

| | | | | Exposure | | | | | | Outcome | | | | | | | |
|---|---|---|---|---|---|---|---|---|---|---|---|---|---|---|---|---|---|
| SNP | Chr | Position (bp) | EA/OA | $\hat{\gamma}_o$ | SE | $\hat{\gamma}_f$ | SE | $\hat{\gamma}_m$ | SE | $\hat{\beta}_o$ | SE | $\hat{\beta}_f$ | SE | $\hat{\beta}_m$ | SE | $F$ | Strict |
| rs7551672 | 1 | 237262184 | A/G | 0.089661 | 0.018755 | -0.128072 | 0.037181 | -0.040828 | 0.035211 | -0.027293 | 0.032128 | 0.063813 | 0.060579 | 0.005521 | 0.057883 | 22.855 | No |
| rs6546702 | 2 | 71743640 | C/T | -0.052493 | 0.011286 | 0.078685 | 0.022744 | 0.026947 | 0.020535 | -0.007871 | 0.018758 | 0.051819 | 0.037973 | -0.036377 | 0.034669 | 21.633 | No |
| rs79262587 | 2 | 163230011 | C/T | 0.207652 | 0.044659 | -0.103347 | 0.089282 | -0.289636 | 0.086646 | -0.008655 | 0.073588 | 0.196835 | 0.141606 | -0.147142 | 0.139439 | 21.620 | No |
| rs56748382 | 3 | 178813303 | A/G | -0.083477 | 0.017399 | 0.070332 | 0.036397 | 0.079683 | 0.034033 | -0.026772 | 0.029118 | -0.043831 | 0.059746 | 0.052722 | 0.057603 | 23.019 | No |
| rs72671870 | 4 | 106659345 | A/C | 0.107183 | 0.018458 | 0.003814 | 0.036679 | -0.099373 | 0.033911 | -0.025383 | 0.031377 | 0.019618 | 0.060473 | 0.027840 | 0.057036 | 33.720 | Yes |
| rs9273873 | 6 | 32629650 | C/T | -0.060706 | 0.010963 | 0.043742 | 0.021959 | 0.020026 | 0.020077 | 0.042323 | 0.018495 | -0.017299 | 0.036090 | -0.041742 | 0.033087 | 30.662 | Yes |
| rs9376478 | 6 | 140204777 | A/G | -0.052314 | 0.011362 | 0.059586 | 0.022874 | 0.010241 | 0.021034 | 0.021337 | 0.018758 | -0.005889 | 0.037273 | -0.028684 | 0.034916 | 21.200 | No |
| rs17352471 | 7 | 75233647 | A/C | 0.060834 | 0.011453 | -0.035664 | 0.022463 | -0.076533 | 0.020999 | 0.011229 | 0.019346 | 0.020016 | 0.038025 | -0.047631 | 0.035613 | 28.213 | No |
| rs74149419 | 10 | 77044113 | C/G | -0.046960 | 0.009789 | 0.047704 | 0.019647 | 0.037213 | 0.018444 | -0.011775 | 0.016470 | -0.011565 | 0.032805 | 0.032995 | 0.031353 | 23.013 | No |
| rs2256413 | 10 | 78315334 | G/A | -0.049944 | 0.009348 | 0.045087 | 0.018763 | 0.005541 | 0.017296 | 0.001319 | 0.015589 | 0.043205 | 0.030845 | -0.023468 | 0.028706 | 28.545 | No |
| rs11606755 | 11 | 6295865 | C/T | 0.060151 | 0.013058 | -0.047980 | 0.025854 | -0.064892 | 0.023745 | -0.006527 | 0.022126 | 0.001686 | 0.042953 | -0.011111 | 0.040052 | 21.219 | No |
| rs117243820 | 13 | 43422758 | C/T | 0.165551 | 0.035247 | -0.106840 | 0.074993 | -0.219718 | 0.070704 | 0.025728 | 0.058177 | -0.070530 | 0.125864 | 0.054683 | 0.117780 | 22.061 | No |
| rs1470123 | 15 | 66990133 | G/C | 0.046288 | 0.009798 | -0.039530 | 0.019730 | -0.047979 | 0.017855 | -0.007187 | 0.016447 | 0.018447 | 0.032580 | -0.005913 | 0.029991 | 22.318 | No |

**Table S358:** $FEV_1 \rightarrow$ Depressive symptoms (13 SNPs, 2 at the stricter selection threshold)

| | | | | Exposure | | | | | | Outcome | | | | | | | |
|---|---|---|---|---|---|---|---|---|---|---|---|---|---|---|---|---|---|
| SNP | Chr | Position (bp) | EA/OA | $\hat{\gamma}_o$ | SE | $\hat{\gamma}_f$ | SE | $\hat{\gamma}_m$ | SE | $\hat{\beta}_o$ | SE | $\hat{\beta}_f$ | SE | $\hat{\beta}_m$ | SE | $F$ | Strict |
| rs7551672 | 1 | 237262184 | A/G | 0.089661 | 0.018755 | -0.128072 | 0.037181 | -0.040828 | 0.035211 | -0.031740 | 0.020944 | -0.002261 | 0.041335 | 0.078243 | 0.039173 | 22.855 | No |
| rs6546702 | 2 | 71743640 | C/T | -0.052493 | 0.011286 | 0.078685 | 0.022744 | 0.026947 | 0.020535 | 0.007401 | 0.012625 | 0.034233 | 0.025321 | -0.054445 | 0.022860 | 21.633 | No |
| rs79262587 | 2 | 163230011 | C/T | 0.207652 | 0.044659 | -0.103347 | 0.089282 | -0.289636 | 0.086646 | 0.022523 | 0.048895 | -0.030931 | 0.098501 | 0.020562 | 0.095709 | 21.620 | No |
| rs56748382 | 3 | 178813303 | A/G | -0.083477 | 0.017399 | 0.070332 | 0.036397 | 0.079683 | 0.034033 | 0.017368 | 0.019385 | 0.017893 | 0.040290 | -0.036903 | 0.037915 | 23.019 | No |
| rs72671870 | 4 | 106659345 | A/C | 0.107183 | 0.018458 | 0.003814 | 0.036679 | -0.099373 | 0.033911 | 0.013429 | 0.020631 | -0.046066 | 0.040976 | 0.010813 | 0.037902 | 33.720 | Yes |
| rs9273873 | 6 | 32629650 | C/T | -0.060706 | 0.010963 | 0.043742 | 0.021959 | 0.020026 | 0.020077 | -0.019512 | 0.012275 | 0.028093 | 0.024643 | -0.001810 | 0.022538 | 30.662 | Yes |
| rs9376478 | 6 | 140204777 | A/G | -0.052314 | 0.011362 | 0.059586 | 0.022874 | 0.010241 | 0.021034 | -0.017130 | 0.012715 | -0.017313 | 0.025673 | 0.041028 | 0.023594 | 21.200 | No |
| rs17352471 | 7 | 75233647 | A/C | 0.060834 | 0.011453 | -0.035664 | 0.022463 | -0.076533 | 0.020999 | 0.009537 | 0.012805 | 0.013336 | 0.025221 | -0.033442 | 0.023536 | 28.213 | No |
| rs74149419 | 10 | 77044113 | C/G | -0.046960 | 0.009789 | 0.047704 | 0.019647 | 0.037213 | 0.018444 | -0.004405 | 0.010959 | 0.048319 | 0.021928 | -0.026706 | 0.020539 | 23.013 | No |
| rs2256413 | 10 | 78315334 | G/A | -0.049944 | 0.009348 | 0.045087 | 0.018763 | 0.005541 | 0.017296 | 0.010927 | 0.010449 | -0.002187 | 0.020996 | -0.024041 | 0.019361 | 28.545 | No |
| rs11606755 | 11 | 6295865 | C/T | 0.060151 | 0.013058 | -0.047980 | 0.025854 | -0.064892 | 0.023745 | 0.004093 | 0.014580 | -0.020509 | 0.028816 | 0.013729 | 0.026449 | 21.219 | No |
| rs117243820 | 13 | 43422758 | C/T | 0.165551 | 0.035247 | -0.106840 | 0.074993 | -0.219718 | 0.070704 | -0.021979 | 0.039336 | 0.041409 | 0.084830 | -0.000072 | 0.078733 | 22.061 | No |
| rs1470123 | 15 | 66990133 | G/C | 0.046288 | 0.009798 | -0.039530 | 0.019730 | -0.047979 | 0.017855 | 0.002657 | 0.010985 | -0.052351 | 0.022051 | 0.046420 | 0.019920 | 22.318 | No |

**Table S359:** $FEV_1 \rightarrow$ Diastolic blood pressure (13 SNPs, 2 at the stricter selection threshold)

| | | | | Exposure | | | | | | Outcome | | | | | | | |
|---|---|---|---|---|---|---|---|---|---|---|---|---|---|---|---|---|---|
| SNP | Chr | Position (bp) | EA/OA | $\hat{\gamma}_o$ | SE | $\hat{\gamma}_f$ | SE | $\hat{\gamma}_m$ | SE | $\hat{\beta}_o$ | SE | $\hat{\beta}_f$ | SE | $\hat{\beta}_m$ | SE | $F$ | Strict |
| rs7551672 | 1 | 237262184 | A/G | 0.089661 | 0.018755 | -0.128072 | 0.037181 | -0.040828 | 0.035211 | -0.004383 | 0.020203 | -0.003086 | 0.040580 | 0.018860 | 0.038538 | 22.855 | No |
| rs6546702 | 2 | 71743640 | C/T | -0.052493 | 0.011286 | 0.078685 | 0.022744 | 0.026947 | 0.020535 | 0.007561 | 0.012106 | 0.001585 | 0.024704 | -0.016953 | 0.022365 | 21.633 | No |
| rs79262587 | 2 | 163230011 | C/T | 0.207652 | 0.044659 | -0.103347 | 0.089282 | -0.289636 | 0.086646 | -0.038494 | 0.047161 | 0.061099 | 0.096472 | 0.030611 | 0.093893 | 21.620 | No |
| rs56748382 | 3 | 178813303 | A/G | -0.083477 | 0.017399 | 0.070332 | 0.036397 | 0.079683 | 0.034033 | 0.005920 | 0.018768 | 0.065631 | 0.039542 | -0.062798 | 0.037188 | 23.019 | No |
| rs72671870 | 4 | 106659345 | A/C | 0.107183 | 0.018458 | 0.003814 | 0.036679 | -0.099373 | 0.033911 | 0.032311 | 0.019889 | 0.038412 | 0.039744 | -0.082999 | 0.036920 | 33.720 | Yes |
| rs9273873 | 6 | 32629650 | C/T | -0.060706 | 0.010963 | 0.043742 | 0.021959 | 0.020026 | 0.020077 | -0.019659 | 0.011784 | 0.013817 | 0.023893 | -0.018122 | 0.021884 | 30.662 | Yes |
| rs9376478 | 6 | 140204777 | A/G | -0.052314 | 0.011362 | 0.059586 | 0.022874 | 0.010241 | 0.021034 | -0.017174 | 0.012214 | 0.014819 | 0.024930 | 0.013148 | 0.022975 | 21.200 | No |
| rs17352471 | 7 | 75233647 | A/C | 0.060834 | 0.011453 | -0.035664 | 0.022463 | -0.076533 | 0.020999 | 0.002344 | 0.012368 | 0.002943 | 0.024497 | 0.001327 | 0.022880 | 28.213 | No |
| rs74149419 | 10 | 77044113 | C/G | -0.046960 | 0.009789 | 0.047704 | 0.019647 | 0.037213 | 0.018444 | 0.005738 | 0.010557 | -0.028520 | 0.021374 | 0.009578 | 0.020083 | 23.013 | No |
| rs2256413 | 10 | 78315334 | G/A | -0.049944 | 0.009348 | 0.045087 | 0.018763 | 0.005541 | 0.017296 | 0.004337 | 0.010063 | -0.004512 | 0.020413 | 0.003806 | 0.018823 | 28.545 | No |
| rs11606755 | 11 | 6295865 | C/T | 0.060151 | 0.013058 | -0.047980 | 0.025854 | -0.064892 | 0.023745 | 0.000546 | 0.014043 | -0.003778 | 0.028231 | -0.002489 | 0.025941 | 21.219 | No |
| rs117243820 | 13 | 43422758 | C/T | 0.165551 | 0.035247 | -0.106840 | 0.074993 | -0.219718 | 0.070704 | 0.005541 | 0.037891 | 0.017194 | 0.081844 | -0.006508 | 0.076812 | 22.061 | No |
| rs1470123 | 15 | 66990133 | G/C | 0.046288 | 0.009798 | -0.039530 | 0.019730 | -0.047979 | 0.017855 | -0.002055 | 0.010538 | 0.011660 | 0.021501 | -0.012194 | 0.019495 | 22.318 | No |

**Table S360:** $FEV_1$ $\rightarrow$ Drinks per week (13 SNPs, 2 at the stricter selection threshold)

| | | | | Exposure | | | | | | Outcome | | | | | | | |
|---|---|---|---|---|---|---|---|---|---|---|---|---|---|---|---|---|---|
| SNP | Chr | Position (bp) | EA/OA | $\hat{\gamma}_o$ | SE | $\hat{\gamma}_f$ | SE | $\hat{\gamma}_m$ | SE | $\hat{\beta}_o$ | SE | $\hat{\beta}_f$ | SE | $\hat{\beta}_m$ | SE | $F$ | Strict |
| rs7551672 | 1 | 237262184 | A/G | 0.089661 | 0.018755 | -0.128072 | 0.037181 | -0.040828 | 0.035211 | -0.046036 | 0.036109 | 0.018135 | 0.070940 | 0.094278 | 0.068135 | 22.855 | No |
| rs6546702 | 2 | 71743640 | C/T | -0.052493 | 0.011286 | 0.078685 | 0.022744 | 0.026947 | 0.020535 | -0.020858 | 0.021345 | 0.020917 | 0.042822 | 0.022371 | 0.038860 | 21.633 | No |
| rs79262587 | 2 | 163230011 | C/T | 0.207652 | 0.044659 | -0.103347 | 0.089282 | -0.289636 | 0.086646 | 0.086825 | 0.087104 | -0.125769 | 0.166362 | -0.032624 | 0.167996 | 21.620 | No |
| rs56748382 | 3 | 178813303 | A/G | -0.083477 | 0.017399 | 0.070332 | 0.036397 | 0.079683 | 0.034033 | -0.013866 | 0.032943 | -0.019756 | 0.070698 | 0.040675 | 0.065810 | 23.019 | No |
| rs72671870 | 4 | 106659345 | A/C | 0.107183 | 0.018458 | 0.003814 | 0.036679 | -0.099373 | 0.033911 | -0.001404 | 0.035199 | 0.077375 | 0.069033 | -0.076418 | 0.066144 | 33.720 | Yes |
| rs9273873 | 6 | 32629650 | C/T | -0.060706 | 0.010963 | 0.043742 | 0.021959 | 0.020026 | 0.020077 | 0.006711 | 0.020678 | -0.000044 | 0.041795 | -0.003420 | 0.038167 | 30.662 | Yes |
| rs9376478 | 6 | 140204777 | A/G | -0.052314 | 0.011362 | 0.059586 | 0.022874 | 0.010241 | 0.021034 | -0.006065 | 0.021524 | 0.019033 | 0.043428 | -0.016693 | 0.039267 | 21.200 | No |
| rs17352471 | 7 | 75233647 | A/C | 0.060834 | 0.011453 | -0.035664 | 0.022463 | -0.076533 | 0.020999 | -0.002534 | 0.021742 | -0.065249 | 0.042616 | 0.068464 | 0.040721 | 28.213 | No |
| rs74149419 | 10 | 77044113 | C/G | -0.046960 | 0.009789 | 0.047704 | 0.019647 | 0.037213 | 0.018444 | 0.019087 | 0.018484 | -0.025235 | 0.037414 | 0.004107 | 0.035169 | 23.013 | No |
| rs2256413 | 10 | 78315334 | G/A | -0.049944 | 0.009348 | 0.045087 | 0.018763 | 0.005541 | 0.017296 | -0.004099 | 0.017739 | -0.035122 | 0.035963 | 0.031715 | 0.033275 | 28.545 | No |
| rs11606755 | 11 | 6295865 | C/T | 0.060151 | 0.013058 | -0.047980 | 0.025854 | -0.064892 | 0.023745 | -0.022374 | 0.024616 | 0.051087 | 0.050441 | 0.005813 | 0.046801 | 21.219 | No |
| rs117243820 | 13 | 43422758 | C/T | 0.165551 | 0.035247 | -0.106840 | 0.074993 | -0.219718 | 0.070704 | 0.003620 | 0.063982 | 0.034222 | 0.145407 | -0.081902 | 0.137548 | 22.061 | No |
| rs1470123 | 15 | 66990133 | G/C | 0.046288 | 0.009798 | -0.039530 | 0.019730 | -0.047979 | 0.017855 | -0.024949 | 0.018531 | -0.014412 | 0.037486 | 0.060138 | 0.033743 | 22.318 | No |

**Table S361:** $FEV_1$ $\rightarrow$ Eczema (13 SNPs, 2 at the stricter selection threshold)

| | | | | Exposure | | | | | | Outcome | | | | | | | |
|---|---|---|---|---|---|---|---|---|---|---|---|---|---|---|---|---|---|
| SNP | Chr | Position (bp) | EA/OA | $\hat{\gamma}_o$ | SE | $\hat{\gamma}_f$ | SE | $\hat{\gamma}_m$ | SE | $\hat{\beta}_o$ | SE | $\hat{\beta}_f$ | SE | $\hat{\beta}_m$ | SE | $F$ | Strict |
| rs7551672 | 1 | 237262184 | A/G | 0.089661 | 0.018755 | -0.128072 | 0.037181 | -0.040828 | 0.035211 | 0.001021 | 0.003704 | -0.009093 | 0.007354 | 0.004217 | 0.006995 | 22.855 | No |
| rs6546702 | 2 | 71743640 | C/T | -0.052493 | 0.011286 | 0.078685 | 0.022744 | 0.026947 | 0.020535 | -0.001177 | 0.002252 | 0.004301 | 0.004534 | -0.001700 | 0.004083 | 21.633 | No |
| rs79262587 | 2 | 163230011 | C/T | 0.207652 | 0.044659 | -0.103347 | 0.089282 | -0.289636 | 0.086646 | 0.002171 | 0.008825 | -0.012718 | 0.017827 | 0.010191 | 0.017547 | 21.620 | No |
| rs56748382 | 3 | 178813303 | A/G | -0.083477 | 0.017399 | 0.070332 | 0.036397 | 0.079683 | 0.034033 | -0.002819 | 0.003477 | 0.007827 | 0.007244 | 0.001861 | 0.006817 | 23.019 | No |
| rs72671870 | 4 | 106659345 | A/C | 0.107183 | 0.018458 | 0.003814 | 0.036679 | -0.099373 | 0.033911 | -0.001646 | 0.003671 | -0.011174 | 0.007257 | 0.015200 | 0.006745 | 33.720 | Yes |
| rs9273873 | 6 | 32629650 | C/T | -0.060706 | 0.010963 | 0.043742 | 0.021959 | 0.020026 | 0.020077 | -0.001522 | 0.002194 | 0.000541 | 0.004376 | 0.000524 | 0.003987 | 30.662 | Yes |
| rs9376478 | 6 | 140204777 | A/G | -0.052314 | 0.011362 | 0.059586 | 0.022874 | 0.010241 | 0.021034 | -0.002443 | 0.002270 | 0.009545 | 0.004591 | -0.003952 | 0.004206 | 21.200 | No |
| rs17352471 | 7 | 75233647 | A/C | 0.060834 | 0.011453 | -0.035664 | 0.022463 | -0.076533 | 0.020999 | -0.002158 | 0.002286 | -0.007487 | 0.004499 | 0.011671 | 0.004201 | 28.213 | No |
| rs74149419 | 10 | 77044113 | C/G | -0.046960 | 0.009789 | 0.047704 | 0.019647 | 0.037213 | 0.018444 | -0.001542 | 0.001950 | -0.003949 | 0.003910 | 0.007845 | 0.003663 | 23.013 | No |
| rs2256413 | 10 | 78315334 | G/A | -0.049944 | 0.009348 | 0.045087 | 0.018763 | 0.005541 | 0.017296 | -0.000313 | 0.001867 | 0.004178 | 0.003738 | -0.003138 | 0.003436 | 28.545 | No |
| rs11606755 | 11 | 6295865 | C/T | 0.060151 | 0.013058 | -0.047980 | 0.025854 | -0.064892 | 0.023745 | -0.003847 | 0.002602 | 0.005789 | 0.005126 | 0.002469 | 0.004709 | 21.219 | No |
| rs117243820 | 13 | 43422758 | C/T | 0.165551 | 0.035247 | -0.106840 | 0.074993 | -0.219718 | 0.070704 | 0.000807 | 0.007020 | -0.020940 | 0.014917 | 0.022118 | 0.013926 | 22.061 | No |
| rs1470123 | 15 | 66990133 | G/C | 0.046288 | 0.009798 | -0.039530 | 0.019730 | -0.047979 | 0.017855 | 0.003125 | 0.001962 | -0.011804 | 0.003948 | 0.007448 | 0.003566 | 22.318 | No |

**Table S362:** $FEV_1 \rightarrow$ Educational attainment (13 SNPs, 2 at the stricter selection threshold)

| | | | | Exposure | | | | | | Outcome | | | | | | | |
|---|---|---|---|---|---|---|---|---|---|---|---|---|---|---|---|---|---|
| SNP | Chr | Position (bp) | EA/OA | $\hat{\gamma}_o$ | SE | $\hat{\gamma}_f$ | SE | $\hat{\gamma}_m$ | SE | $\hat{\beta}_o$ | SE | $\hat{\beta}_f$ | SE | $\hat{\beta}_m$ | SE | $F$ | Strict |
| rs7551672 | 1 | 237262184 | A/G | 0.089661 | 0.018755 | -0.128072 | 0.037181 | -0.040828 | 0.035211 | -0.023925 | 0.018533 | 0.012689 | 0.036668 | 0.039014 | 0.034796 | 22.855 | No |
| rs6546702 | 2 | 71743640 | C/T | -0.052493 | 0.011286 | 0.078685 | 0.022744 | 0.026947 | 0.020535 | 0.010370 | 0.011048 | -0.024168 | 0.022276 | 0.005155 | 0.020201 | 21.633 | No |
| rs79262587 | 2 | 163230011 | C/T | 0.207652 | 0.044659 | -0.103347 | 0.089282 | -0.289636 | 0.086646 | 0.007362 | 0.043457 | -0.036610 | 0.087362 | 0.032268 | 0.085416 | 21.620 | No |
| rs56748382 | 3 | 178813303 | A/G | -0.083477 | 0.017399 | 0.070332 | 0.036397 | 0.079683 | 0.034033 | 0.023370 | 0.017255 | -0.007633 | 0.035765 | -0.068058 | 0.033688 | 23.019 | No |
| rs72671870 | 4 | 106659345 | A/C | 0.107183 | 0.018458 | 0.003814 | 0.036679 | -0.099373 | 0.033911 | 0.004333 | 0.018267 | 0.019092 | 0.036080 | -0.033409 | 0.033514 | 33.720 | Yes |
| rs9273873 | 6 | 32629650 | C/T | -0.060706 | 0.010963 | 0.043742 | 0.021959 | 0.020026 | 0.020077 | 0.022064 | 0.010758 | -0.011106 | 0.021557 | -0.033297 | 0.019800 | 30.662 | Yes |
| rs9376478 | 6 | 140204777 | A/G | -0.052314 | 0.011362 | 0.059586 | 0.022874 | 0.010241 | 0.021034 | -0.006123 | 0.011164 | 0.035096 | 0.022487 | -0.014021 | 0.020765 | 21.200 | No |
| rs17352471 | 7 | 75233647 | A/C | 0.060834 | 0.011453 | -0.035664 | 0.022463 | -0.076533 | 0.020999 | 0.001620 | 0.011378 | 0.012490 | 0.022169 | -0.010116 | 0.020742 | 28.213 | No |
| rs74149419 | 10 | 77044113 | C/G | -0.046960 | 0.009789 | 0.047704 | 0.019647 | 0.037213 | 0.018444 | -0.008996 | 0.009713 | 0.005724 | 0.019376 | 0.012995 | 0.018234 | 23.013 | No |
| rs2256413 | 10 | 78315334 | G/A | -0.049944 | 0.009348 | 0.045087 | 0.018763 | 0.005541 | 0.017296 | 0.004853 | 0.009223 | -0.001956 | 0.018469 | 0.006451 | 0.017053 | 28.545 | No |
| rs11606755 | 11 | 6295865 | C/T | 0.060151 | 0.013058 | -0.047980 | 0.025854 | -0.064892 | 0.023745 | 0.007143 | 0.012844 | 0.028110 | 0.025538 | -0.044427 | 0.023542 | 21.219 | No |
| rs117243820 | 13 | 43422758 | C/T | 0.165551 | 0.035247 | -0.106840 | 0.074993 | -0.219718 | 0.070704 | -0.055837 | 0.034873 | 0.097629 | 0.073878 | 0.002982 | 0.069219 | 22.061 | No |
| rs1470123 | 15 | 66990133 | G/C | 0.046288 | 0.009798 | -0.039530 | 0.019730 | -0.047979 | 0.017855 | 0.004266 | 0.009584 | 0.008506 | 0.019381 | -0.015067 | 0.017616 | 22.318 | No |

**Table S363:** $FEV_1 \rightarrow$ Ever smoked (13 SNPs, 2 at the stricter selection threshold)

| | | | | Exposure | | | | | | Outcome | | | | | | | |
|---|---|---|---|---|---|---|---|---|---|---|---|---|---|---|---|---|---|
| SNP | Chr | Position (bp) | EA/OA | $\hat{\gamma}_o$ | SE | $\hat{\gamma}_f$ | SE | $\hat{\gamma}_m$ | SE | $\hat{\beta}_o$ | SE | $\hat{\beta}_f$ | SE | $\hat{\beta}_m$ | SE | $F$ | Strict |
| rs7551672 | 1 | 237262184 | A/G | 0.089661 | 0.018755 | -0.128072 | 0.037181 | -0.040828 | 0.035211 | -0.012308 | 0.009931 | 0.026139 | 0.019968 | -0.000676 | 0.018908 | 22.855 | No |
| rs6546702 | 2 | 71743640 | C/T | -0.052493 | 0.011286 | 0.078685 | 0.022744 | 0.026947 | 0.020535 | -0.007098 | 0.005964 | 0.016356 | 0.012140 | -0.000554 | 0.010983 | 21.633 | No |
| rs79262587 | 2 | 163230011 | C/T | 0.207652 | 0.044659 | -0.103347 | 0.089282 | -0.289636 | 0.086646 | -0.000902 | 0.023239 | 0.056183 | 0.047414 | -0.042094 | 0.046000 | 21.620 | No |
| rs56748382 | 3 | 178813303 | A/G | -0.083477 | 0.017399 | 0.070332 | 0.036397 | 0.079683 | 0.034033 | -0.015435 | 0.009211 | 0.014358 | 0.019452 | 0.012039 | 0.018251 | 23.019 | No |
| rs72671870 | 4 | 106659345 | A/C | 0.107183 | 0.018458 | 0.003814 | 0.036679 | -0.099373 | 0.033911 | -0.006179 | 0.009787 | -0.003226 | 0.019569 | 0.018762 | 0.018175 | 33.720 | Yes |
| rs9273873 | 6 | 32629650 | C/T | -0.060706 | 0.010963 | 0.043742 | 0.021959 | 0.020026 | 0.020077 | 0.005703 | 0.005806 | -0.008495 | 0.011764 | -0.009976 | 0.010763 | 30.662 | Yes |
| rs9376478 | 6 | 140204777 | A/G | -0.052314 | 0.011362 | 0.059586 | 0.022874 | 0.010241 | 0.021034 | -0.006187 | 0.006014 | 0.002740 | 0.012276 | 0.001745 | 0.011302 | 21.200 | No |
| rs17352471 | 7 | 75233647 | A/C | 0.060834 | 0.011453 | -0.035664 | 0.022463 | -0.076533 | 0.020999 | 0.001058 | 0.006072 | -0.000526 | 0.012042 | -0.002953 | 0.011246 | 28.213 | No |
| rs74149419 | 10 | 77044113 | C/G | -0.046960 | 0.009789 | 0.047704 | 0.019647 | 0.037213 | 0.018444 | -0.000999 | 0.005191 | 0.015945 | 0.010513 | -0.014174 | 0.009872 | 23.013 | No |
| rs2256413 | 10 | 78315334 | G/A | -0.049944 | 0.009348 | 0.045087 | 0.018763 | 0.005541 | 0.017296 | -0.003649 | 0.004949 | 0.009054 | 0.010036 | 0.001115 | 0.009261 | 28.545 | No |
| rs11606755 | 11 | 6295865 | C/T | 0.060151 | 0.013058 | -0.047980 | 0.025854 | -0.064892 | 0.023745 | 0.000206 | 0.006905 | -0.008131 | 0.013888 | 0.009299 | 0.012760 | 21.219 | No |
| rs117243820 | 13 | 43422758 | C/T | 0.165551 | 0.035247 | -0.106840 | 0.074993 | -0.219718 | 0.070704 | 0.005599 | 0.018613 | 0.037309 | 0.040268 | -0.054288 | 0.037741 | 22.061 | No |
| rs1470123 | 15 | 66990133 | G/C | 0.046288 | 0.009798 | -0.039530 | 0.019730 | -0.047979 | 0.017855 | -0.006461 | 0.005189 | 0.013360 | 0.010548 | 0.000083 | 0.009550 | 22.318 | No |

**Table S364:** $FEV_1$ $\rightarrow$ Ever used cannabis (13 SNPs, 2 at the stricter selection threshold)

| | | | | Exposure | | | | | | Outcome | | | | | | | |
|---|---|---|---|---|---|---|---|---|---|---|---|---|---|---|---|---|---|
| SNP | Chr | Position (bp) | EA/OA | $\hat{\gamma}_o$ | SE | $\hat{\gamma}_f$ | SE | $\hat{\gamma}_m$ | SE | $\hat{\beta}_o$ | SE | $\hat{\beta}_f$ | SE | $\hat{\beta}_m$ | SE | $F$ | Strict |
| rs7551672 | 1 | 237262184 | A/G | 0.089661 | 0.018755 | -0.128072 | 0.037181 | -0.040828 | 0.035211 | 0.003055 | 0.014097 | 0.053762 | 0.027771 | -0.056187 | 0.026721 | 22.855 | No |
| rs6546702 | 2 | 71743640 | C/T | -0.052493 | 0.011286 | 0.078685 | 0.022744 | 0.026947 | 0.020535 | 0.003618 | 0.008320 | -0.017601 | 0.016774 | 0.013642 | 0.015243 | 21.633 | No |
| rs79262587 | 2 | 163230011 | C/T | 0.207652 | 0.044659 | -0.103347 | 0.089282 | -0.289636 | 0.086646 | 0.030698 | 0.033967 | 0.087795 | 0.065076 | -0.140093 | 0.065713 | 21.620 | No |
| rs56748382 | 3 | 178813303 | A/G | -0.083477 | 0.017399 | 0.070332 | 0.036397 | 0.079683 | 0.034033 | 0.015256 | 0.012850 | -0.032422 | 0.027662 | -0.005491 | 0.025762 | 23.019 | No |
| rs72671870 | 4 | 106659345 | A/C | 0.107183 | 0.018458 | 0.003814 | 0.036679 | -0.099373 | 0.033911 | 0.004666 | 0.013739 | -0.029856 | 0.027019 | 0.023268 | 0.025891 | 33.720 | Yes |
| rs9273873 | 6 | 32629650 | C/T | -0.060706 | 0.010963 | 0.043742 | 0.021959 | 0.020026 | 0.020077 | -0.006098 | 0.008061 | -0.007046 | 0.016349 | 0.012531 | 0.014942 | 30.662 | Yes |
| rs9376478 | 6 | 140204777 | A/G | -0.052314 | 0.011362 | 0.059586 | 0.022874 | 0.010241 | 0.021034 | -0.013584 | 0.008395 | 0.015192 | 0.017019 | 0.005417 | 0.015396 | 21.200 | No |
| rs17352471 | 7 | 75233647 | A/C | 0.060834 | 0.011453 | -0.035664 | 0.022463 | -0.076533 | 0.020999 | 0.028022 | 0.008484 | -0.033819 | 0.016707 | -0.019766 | 0.015984 | 28.213 | No |
| rs74149419 | 10 | 77044113 | C/G | -0.046960 | 0.009789 | 0.047704 | 0.019647 | 0.037213 | 0.018444 | 0.000316 | 0.007212 | -0.015048 | 0.014657 | 0.010352 | 0.013778 | 23.013 | No |
| rs2256413 | 10 | 78315334 | G/A | -0.049944 | 0.009348 | 0.045087 | 0.018763 | 0.005541 | 0.017296 | -0.005352 | 0.006920 | 0.008251 | 0.014087 | 0.002751 | 0.013036 | 28.545 | No |
| rs11606755 | 11 | 6295865 | C/T | 0.060151 | 0.013058 | -0.047980 | 0.025854 | -0.064892 | 0.023745 | 0.011086 | 0.009602 | -0.004206 | 0.019739 | -0.012840 | 0.018321 | 21.219 | No |
| rs117243820 | 13 | 43422758 | C/T | 0.165551 | 0.035247 | -0.106840 | 0.074993 | -0.219718 | 0.070704 | -0.001692 | 0.024966 | -0.058552 | 0.056868 | 0.062739 | 0.053799 | 22.061 | No |
| rs1470123 | 15 | 66990133 | G/C | 0.046288 | 0.009798 | -0.039530 | 0.019730 | -0.047979 | 0.017855 | -0.009911 | 0.007223 | 0.018882 | 0.014671 | 0.004470 | 0.013223 | 22.318 | No |

**Table S365:** $FEV_1$ $\rightarrow$ Hay fever (13 SNPs, 2 at the stricter selection threshold)

| | | | | Exposure | | | | | | Outcome | | | | | | | |
|---|---|---|---|---|---|---|---|---|---|---|---|---|---|---|---|---|---|
| SNP | Chr | Position (bp) | EA/OA | $\hat{\gamma}_o$ | SE | $\hat{\gamma}_f$ | SE | $\hat{\gamma}_m$ | SE | $\hat{\beta}_o$ | SE | $\hat{\beta}_f$ | SE | $\hat{\beta}_m$ | SE | $F$ | Strict |
| rs7551672 | 1 | 237262184 | A/G | 0.089661 | 0.018755 | -0.128072 | 0.037181 | -0.040828 | 0.035211 | -0.002963 | 0.008141 | -0.019867 | 0.016567 | 0.027349 | 0.015812 | 22.855 | No |
| rs6546702 | 2 | 71743640 | C/T | -0.052493 | 0.011286 | 0.078685 | 0.022744 | 0.026947 | 0.020535 | -0.002713 | 0.004905 | 0.002672 | 0.010102 | 0.001906 | 0.009146 | 21.633 | No |
| rs79262587 | 2 | 163230011 | C/T | 0.207652 | 0.044659 | -0.103347 | 0.089282 | -0.289636 | 0.086646 | -0.019995 | 0.019174 | 0.063172 | 0.039436 | -0.035972 | 0.038631 | 21.620 | No |
| rs56748382 | 3 | 178813303 | A/G | -0.083477 | 0.017399 | 0.070332 | 0.036397 | 0.079683 | 0.034033 | -0.002194 | 0.007497 | -0.001019 | 0.016237 | -0.001269 | 0.015246 | 23.019 | No |
| rs72671870 | 4 | 106659345 | A/C | 0.107183 | 0.018458 | 0.003814 | 0.036679 | -0.099373 | 0.033911 | 0.002029 | 0.007983 | -0.017620 | 0.016032 | 0.012817 | 0.014998 | 33.720 | Yes |
| rs9273873 | 6 | 32629650 | C/T | -0.060706 | 0.010963 | 0.043742 | 0.021959 | 0.020026 | 0.020077 | 0.005581 | 0.004758 | -0.004437 | 0.009676 | 0.002929 | 0.008889 | 30.662 | Yes |
| rs9376478 | 6 | 140204777 | A/G | -0.052314 | 0.011362 | 0.059586 | 0.022874 | 0.010241 | 0.021034 | -0.003088 | 0.004930 | 0.006308 | 0.010202 | 0.001815 | 0.009419 | 21.200 | No |
| rs17352471 | 7 | 75233647 | A/C | 0.060834 | 0.011453 | -0.035664 | 0.022463 | -0.076533 | 0.020999 | -0.004611 | 0.004983 | 0.017798 | 0.009981 | -0.002525 | 0.009363 | 28.213 | No |
| rs74149419 | 10 | 77044113 | C/G | -0.046960 | 0.009789 | 0.047704 | 0.019647 | 0.037213 | 0.018444 | -0.005674 | 0.004266 | -0.004100 | 0.008764 | 0.014441 | 0.008269 | 23.013 | No |
| rs2256413 | 10 | 78315334 | G/A | -0.049944 | 0.009348 | 0.045087 | 0.018763 | 0.005541 | 0.017296 | 0.000669 | 0.004066 | -0.013896 | 0.008297 | 0.009409 | 0.007676 | 28.545 | No |
| rs11606755 | 11 | 6295865 | C/T | 0.060151 | 0.013058 | -0.047980 | 0.025854 | -0.064892 | 0.023745 | -0.004155 | 0.005662 | 0.006379 | 0.011433 | -0.003084 | 0.010533 | 21.219 | No |
| rs117243820 | 13 | 43422758 | C/T | 0.165551 | 0.035247 | -0.106840 | 0.074993 | -0.219718 | 0.070704 | -0.015557 | 0.015110 | 0.005444 | 0.032950 | 0.019467 | 0.031070 | 22.061 | No |
| rs1470123 | 15 | 66990133 | G/C | 0.046288 | 0.009798 | -0.039530 | 0.019730 | -0.047979 | 0.017855 | -0.001103 | 0.004278 | -0.001605 | 0.008789 | 0.002829 | 0.007979 | 22.318 | No |

**Table S366:** $FEV_1 \rightarrow$ HDL cholesterol (13 SNPs, 2 at the stricter selection threshold)

| | | | | Exposure | | | | | | Outcome | | | | | | | |
|---|---|---|---|---|---|---|---|---|---|---|---|---|---|---|---|---|---|
| SNP | Chr | Position (bp) | EA/OA | $\hat{\gamma}_o$ | SE | $\hat{\gamma}_f$ | SE | $\hat{\gamma}_m$ | SE | $\hat{\beta}_o$ | SE | $\hat{\beta}_f$ | SE | $\hat{\beta}_m$ | SE | $F$ | Strict |
| rs7551672 | 1 | 237262184 | A/G | 0.089661 | 0.018755 | -0.128072 | 0.037181 | -0.040828 | 0.035211 | 0.024543 | 0.021278 | 0.012178 | 0.042857 | -0.044594 | 0.040500 | 22.855 | No |
| rs6546702 | 2 | 71743640 | C/T | -0.052493 | 0.011286 | 0.078685 | 0.022744 | 0.026947 | 0.020535 | -0.014088 | 0.012703 | 0.005539 | 0.025728 | 0.019015 | 0.023295 | 21.633 | No |
| rs79262587 | 2 | 163230011 | C/T | 0.207652 | 0.044659 | -0.103347 | 0.089282 | -0.289636 | 0.086646 | 0.016643 | 0.049181 | -0.037850 | 0.099994 | -0.017612 | 0.098125 | 21.620 | No |
| rs56748382 | 3 | 178813303 | A/G | -0.083477 | 0.017399 | 0.070332 | 0.036397 | 0.079683 | 0.034033 | 0.002464 | 0.019720 | -0.061582 | 0.041301 | 0.037066 | 0.038684 | 23.019 | No |
| rs72671870 | 4 | 106659345 | A/C | 0.107183 | 0.018458 | 0.003814 | 0.036679 | -0.099373 | 0.033911 | -0.010635 | 0.020849 | -0.029184 | 0.041438 | 0.032558 | 0.038386 | 33.720 | Yes |
| rs9273873 | 6 | 32629650 | C/T | -0.060706 | 0.010963 | 0.043742 | 0.021959 | 0.020026 | 0.020077 | -0.014174 | 0.012374 | 0.019942 | 0.025006 | -0.011293 | 0.022952 | 30.662 | Yes |
| rs9376478 | 6 | 140204777 | A/G | -0.052314 | 0.011362 | 0.059586 | 0.022874 | 0.010241 | 0.021034 | 0.022525 | 0.012811 | 0.011371 | 0.026076 | -0.033852 | 0.024116 | 21.200 | No |
| rs17352471 | 7 | 75233647 | A/C | 0.060834 | 0.011453 | -0.035664 | 0.022463 | -0.076533 | 0.020999 | -0.009525 | 0.012987 | -0.026861 | 0.025649 | 0.056544 | 0.023972 | 28.213 | No |
| rs74149419 | 10 | 77044113 | C/G | -0.046960 | 0.009789 | 0.047704 | 0.019647 | 0.037213 | 0.018444 | -0.011622 | 0.011077 | 0.052974 | 0.022322 | -0.021024 | 0.020995 | 23.013 | No |
| rs2256413 | 10 | 78315334 | G/A | -0.049944 | 0.009348 | 0.045087 | 0.018763 | 0.005541 | 0.017296 | -0.022998 | 0.010567 | 0.055091 | 0.021366 | -0.016793 | 0.019639 | 28.545 | No |
| rs11606755 | 11 | 6295865 | C/T | 0.060151 | 0.013058 | -0.047980 | 0.025854 | -0.064892 | 0.023745 | 0.020815 | 0.014697 | -0.004519 | 0.029506 | -0.028001 | 0.027105 | 21.219 | No |
| rs117243820 | 13 | 43422758 | C/T | 0.165551 | 0.035247 | -0.106840 | 0.074993 | -0.219718 | 0.070704 | -0.090863 | 0.040036 | 0.155383 | 0.085860 | 0.015293 | 0.079796 | 22.061 | No |
| rs1470123 | 15 | 66990133 | G/C | 0.046288 | 0.009798 | -0.039530 | 0.019730 | -0.047979 | 0.017855 | 0.006471 | 0.011043 | -0.016145 | 0.022483 | 0.013166 | 0.020420 | 22.318 | No |

**Table S367:** $FEV_1 \rightarrow$ Height (13 SNPs, 2 at the stricter selection threshold)

| | | | | Exposure | | | | | | Outcome | | | | | | | |
|---|---|---|---|---|---|---|---|---|---|---|---|---|---|---|---|---|---|
| SNP | Chr | Position (bp) | EA/OA | $\hat{\gamma}_o$ | SE | $\hat{\gamma}_f$ | SE | $\hat{\gamma}_m$ | SE | $\hat{\beta}_o$ | SE | $\hat{\beta}_f$ | SE | $\hat{\beta}_m$ | SE | $F$ | Strict |
| rs7551672 | 1 | 237262184 | A/G | 0.089661 | 0.018755 | -0.128072 | 0.037181 | -0.040828 | 0.035211 | -0.025681 | 0.016743 | 0.000028 | 0.032749 | 0.041533 | 0.031195 | 22.855 | No |
| rs6546702 | 2 | 71743640 | C/T | -0.052493 | 0.011286 | 0.078685 | 0.022744 | 0.026947 | 0.020535 | 0.004302 | 0.009960 | -0.008930 | 0.019880 | -0.013218 | 0.018058 | 21.633 | No |
| rs79262587 | 2 | 163230011 | C/T | 0.207652 | 0.044659 | -0.103347 | 0.089282 | -0.289636 | 0.086646 | -0.025585 | 0.039403 | 0.082457 | 0.078704 | -0.015517 | 0.076992 | 21.620 | No |
| rs56748382 | 3 | 178813303 | A/G | -0.083477 | 0.017399 | 0.070332 | 0.036397 | 0.079683 | 0.034033 | 0.005089 | 0.015605 | -0.051151 | 0.032017 | 0.002339 | 0.030168 | 23.019 | No |
| rs72671870 | 4 | 106659345 | A/C | 0.107183 | 0.018458 | 0.003814 | 0.036679 | -0.099373 | 0.033911 | 0.009125 | 0.016505 | -0.033913 | 0.032381 | 0.032168 | 0.030103 | 33.720 | Yes |
| rs9273873 | 6 | 32629650 | C/T | -0.060706 | 0.010963 | 0.043742 | 0.021959 | 0.020026 | 0.020077 | 0.042946 | 0.009694 | -0.021170 | 0.019267 | -0.009062 | 0.017717 | 30.662 | Yes |
| rs9376478 | 6 | 140204777 | A/G | -0.052314 | 0.011362 | 0.059586 | 0.022874 | 0.010241 | 0.021034 | -0.026035 | 0.010057 | -0.003337 | 0.020064 | 0.023283 | 0.018591 | 21.200 | No |
| rs17352471 | 7 | 75233647 | A/C | 0.060834 | 0.011453 | -0.035664 | 0.022463 | -0.076533 | 0.020999 | 0.014316 | 0.010273 | -0.005605 | 0.019832 | -0.017056 | 0.018617 | 28.213 | No |
| rs74149419 | 10 | 77044113 | C/G | -0.046960 | 0.009789 | 0.047704 | 0.019647 | 0.037213 | 0.018444 | 0.006965 | 0.008788 | -0.014090 | 0.017350 | 0.006539 | 0.016369 | 23.013 | No |
| rs2256413 | 10 | 78315334 | G/A | -0.049944 | 0.009348 | 0.045087 | 0.018763 | 0.005541 | 0.017296 | -0.005883 | 0.008326 | 0.018143 | 0.016555 | 0.007865 | 0.015331 | 28.545 | No |
| rs11606755 | 11 | 6295865 | C/T | 0.060151 | 0.013058 | -0.047980 | 0.025854 | -0.064892 | 0.023745 | 0.010697 | 0.011573 | 0.003013 | 0.022873 | -0.018749 | 0.021130 | 21.219 | No |
| rs117243820 | 13 | 43422758 | C/T | 0.165551 | 0.035247 | -0.106840 | 0.074993 | -0.219718 | 0.070704 | 0.020437 | 0.031613 | 0.013405 | 0.066095 | -0.046458 | 0.061842 | 22.061 | No |
| rs1470123 | 15 | 66990133 | G/C | 0.046288 | 0.009798 | -0.039530 | 0.019730 | -0.047979 | 0.017855 | -0.009511 | 0.008613 | 0.049157 | 0.017282 | -0.012354 | 0.015753 | 22.318 | No |

**Table S368:** $FEV_1$ → Hourly income (13 SNPs, 2 at the stricter selection threshold)

| | | | | Exposure | | | | | | Outcome | | | | | | | |
|---|---|---|---|---|---|---|---|---|---|---|---|---|---|---|---|---|---|
| SNP | Chr | Position (bp) | EA/OA | $\hat{\gamma}_o$ | SE | $\hat{\gamma}_f$ | SE | $\hat{\gamma}_m$ | SE | $\hat{\beta}_o$ | SE | $\hat{\beta}_f$ | SE | $\hat{\beta}_m$ | SE | $F$ | Strict |
| rs7551672 | 1 | 237262184 | A/G | 0.089661 | 0.018755 | -0.128072 | 0.037181 | -0.040828 | 0.035211 | -0.015163 | 0.024330 | -0.039954 | 0.044595 | 0.058177 | 0.041718 | 22.855 | No |
| rs6546702 | 2 | 71743640 | C/T | -0.052493 | 0.011286 | 0.078685 | 0.022744 | 0.026947 | 0.020535 | 0.003537 | 0.014655 | -0.034129 | 0.027316 | 0.028816 | 0.024202 | 21.633 | No |
| rs79262587 | 2 | 163230011 | C/T | 0.207652 | 0.044659 | -0.103347 | 0.089282 | -0.289636 | 0.086646 | -0.024568 | 0.057364 | 0.093017 | 0.105906 | -0.003752 | 0.102206 | 21.620 | No |
| rs56748382 | 3 | 178813303 | A/G | -0.083477 | 0.017399 | 0.070332 | 0.036397 | 0.079683 | 0.034033 | 0.020080 | 0.022532 | -0.028034 | 0.043354 | -0.037981 | 0.040447 | 23.019 | No |
| rs72671870 | 4 | 106659345 | A/C | 0.107183 | 0.018458 | 0.003814 | 0.036679 | -0.099373 | 0.033911 | 0.005044 | 0.024028 | 0.022086 | 0.044001 | -0.026816 | 0.040429 | 33.720 | Yes |
| rs9273873 | 6 | 32629650 | C/T | -0.060706 | 0.010963 | 0.043742 | 0.021959 | 0.020026 | 0.020077 | 0.005210 | 0.014241 | -0.024733 | 0.026232 | 0.016758 | 0.023681 | 30.662 | Yes |
| rs9376478 | 6 | 140204777 | A/G | -0.052314 | 0.011362 | 0.059586 | 0.022874 | 0.010241 | 0.021034 | 0.013882 | 0.014842 | 0.001367 | 0.027466 | -0.015304 | 0.024828 | 21.200 | No |
| rs17352471 | 7 | 75233647 | A/C | 0.060834 | 0.011453 | -0.035664 | 0.022463 | -0.076533 | 0.020999 | -0.013644 | 0.014804 | 0.034200 | 0.026918 | -0.016255 | 0.024911 | 28.213 | No |
| rs74149419 | 10 | 77044113 | C/G | -0.046960 | 0.009789 | 0.047704 | 0.019647 | 0.037213 | 0.018444 | -0.008766 | 0.012618 | 0.020852 | 0.023362 | -0.005790 | 0.021677 | 23.013 | No |
| rs2256413 | 10 | 78315334 | G/A | -0.049944 | 0.009348 | 0.045087 | 0.018763 | 0.005541 | 0.017296 | -0.011135 | 0.012141 | 0.007140 | 0.022441 | 0.030870 | 0.020379 | 28.545 | No |
| rs11606755 | 11 | 6295865 | C/T | 0.060151 | 0.013058 | -0.047980 | 0.025854 | -0.064892 | 0.023745 | -0.001208 | 0.016809 | 0.016930 | 0.030887 | -0.006268 | 0.027897 | 21.219 | No |
| rs117243820 | 13 | 43422758 | C/T | 0.165551 | 0.035247 | -0.106840 | 0.074993 | -0.219718 | 0.070704 | -0.026651 | 0.044596 | 0.063601 | 0.088484 | -0.038624 | 0.082100 | 22.061 | No |
| rs1470123 | 15 | 66990133 | G/C | 0.046288 | 0.009798 | -0.039530 | 0.019730 | -0.047979 | 0.017855 | 0.008381 | 0.012779 | 0.008601 | 0.023690 | -0.027146 | 0.021059 | 22.318 | No |

**Table S369:** $FEV_1$ → Household income (13 SNPs, 2 at the stricter selection threshold)

| | | | | Exposure | | | | | | Outcome | | | | | | | |
|---|---|---|---|---|---|---|---|---|---|---|---|---|---|---|---|---|---|
| SNP | Chr | Position (bp) | EA/OA | $\hat{\gamma}_o$ | SE | $\hat{\gamma}_f$ | SE | $\hat{\gamma}_m$ | SE | $\hat{\beta}_o$ | SE | $\hat{\beta}_f$ | SE | $\hat{\beta}_m$ | SE | $F$ | Strict |
| rs7551672 | 1 | 237262184 | A/G | 0.089661 | 0.018755 | -0.128072 | 0.037181 | -0.040828 | 0.035211 | 0.010236 | 0.019757 | -0.013232 | 0.038862 | 0.003175 | 0.036796 | 22.855 | No |
| rs6546702 | 2 | 71743640 | C/T | -0.052493 | 0.011286 | 0.078685 | 0.022744 | 0.026947 | 0.020535 | -0.002750 | 0.011868 | -0.027027 | 0.023569 | 0.036844 | 0.021229 | 21.633 | No |
| rs79262587 | 2 | 163230011 | C/T | 0.207652 | 0.044659 | -0.103347 | 0.089282 | -0.289636 | 0.086646 | 0.004327 | 0.046032 | 0.040007 | 0.091429 | -0.027014 | 0.089030 | 21.620 | No |
| rs56748382 | 3 | 178813303 | A/G | -0.083477 | 0.017399 | 0.070332 | 0.036397 | 0.079683 | 0.034033 | 0.040002 | 0.018360 | -0.083183 | 0.037681 | -0.014195 | 0.035214 | 23.019 | No |
| rs72671870 | 4 | 106659345 | A/C | 0.107183 | 0.018458 | 0.003814 | 0.036679 | -0.099373 | 0.033911 | 0.004592 | 0.019314 | -0.005318 | 0.037997 | -0.010219 | 0.035045 | 33.720 | Yes |
| rs9273873 | 6 | 32629650 | C/T | -0.060706 | 0.010963 | 0.043742 | 0.021959 | 0.020026 | 0.020077 | 0.010379 | 0.011576 | 0.028579 | 0.022819 | -0.041034 | 0.020786 | 30.662 | Yes |
| rs9376478 | 6 | 140204777 | A/G | -0.052314 | 0.011362 | 0.059586 | 0.022874 | 0.010241 | 0.021034 | -0.007383 | 0.012031 | 0.033031 | 0.023956 | -0.009390 | 0.021930 | 21.200 | No |
| rs17352471 | 7 | 75233647 | A/C | 0.060834 | 0.011453 | -0.035664 | 0.022463 | -0.076533 | 0.020999 | -0.022967 | 0.012101 | 0.046644 | 0.023433 | 0.002983 | 0.021903 | 28.213 | No |
| rs74149419 | 10 | 77044113 | C/G | -0.046960 | 0.009789 | 0.047704 | 0.019647 | 0.037213 | 0.018444 | -0.000691 | 0.010347 | 0.003681 | 0.020498 | -0.001726 | 0.019258 | 23.013 | No |
| rs2256413 | 10 | 78315334 | G/A | -0.049944 | 0.009348 | 0.045087 | 0.018763 | 0.005541 | 0.017296 | -0.017139 | 0.009882 | 0.003698 | 0.019477 | 0.048107 | 0.017892 | 28.545 | No |
| rs11606755 | 11 | 6295865 | C/T | 0.060151 | 0.013058 | -0.047980 | 0.025854 | -0.064892 | 0.023745 | -0.019819 | 0.013765 | 0.016384 | 0.026956 | 0.019633 | 0.024680 | 21.219 | No |
| rs117243820 | 13 | 43422758 | C/T | 0.165551 | 0.035247 | -0.106840 | 0.074993 | -0.219718 | 0.070704 | 0.045808 | 0.037389 | -0.080778 | 0.077553 | 0.004675 | 0.072552 | 22.061 | No |
| rs1470123 | 15 | 66990133 | G/C | 0.046288 | 0.009798 | -0.039530 | 0.019730 | -0.047979 | 0.017855 | -0.006483 | 0.010317 | 0.016995 | 0.020513 | -0.009399 | 0.018508 | 22.318 | No |

**Table S370:** $FEV_1$ → Migraine (13 SNPs, 2 at the stricter selection threshold)

| | | | | Exposure | | | | | | Outcome | | | | | | | |
|---|---|---|---|---|---|---|---|---|---|---|---|---|---|---|---|---|---|
| SNP | Chr | Position (bp) | EA/OA | $\hat{\gamma}_o$ | SE | $\hat{\gamma}_f$ | SE | $\hat{\gamma}_m$ | SE | $\hat{\beta}_o$ | SE | $\hat{\beta}_f$ | SE | $\hat{\beta}_m$ | SE | $F$ | Strict |
| rs7551672 | 1 | 237262184 | A/G | 0.089661 | 0.018755 | -0.128072 | 0.037181 | -0.040828 | 0.035211 | -0.002239 | 0.006451 | 0.008008 | 0.012907 | 0.000522 | 0.012203 | 22.855 | No |
| rs6546702 | 2 | 71743640 | C/T | -0.052493 | 0.011286 | 0.078685 | 0.022744 | 0.026947 | 0.020535 | -0.004998 | 0.003896 | 0.007316 | 0.007817 | 0.000455 | 0.007045 | 21.633 | No |
| rs79262587 | 2 | 163230011 | C/T | 0.207652 | 0.044659 | -0.103347 | 0.089282 | -0.289636 | 0.086646 | -0.018603 | 0.015160 | 0.019863 | 0.030201 | 0.016260 | 0.029442 | 21.620 | No |
| rs56748382 | 3 | 178813303 | A/G | -0.083477 | 0.017399 | 0.070332 | 0.036397 | 0.079683 | 0.034033 | -0.002378 | 0.005988 | 0.013325 | 0.012552 | -0.009372 | 0.011781 | 23.019 | No |
| rs72671870 | 4 | 106659345 | A/C | 0.107183 | 0.018458 | 0.003814 | 0.036679 | -0.099373 | 0.033911 | 0.001644 | 0.006348 | 0.001485 | 0.012591 | 0.000011 | 0.011684 | 33.720 | Yes |
| rs9273873 | 6 | 32629650 | C/T | -0.060706 | 0.010963 | 0.043742 | 0.021959 | 0.020026 | 0.020077 | 0.005087 | 0.003799 | 0.006480 | 0.007596 | -0.014081 | 0.006949 | 30.662 | Yes |
| rs9376478 | 6 | 140204777 | A/G | -0.052314 | 0.011362 | 0.059586 | 0.022874 | 0.010241 | 0.021034 | 0.001985 | 0.003929 | -0.002666 | 0.007950 | -0.002153 | 0.007298 | 21.200 | No |
| rs17352471 | 7 | 75233647 | A/C | 0.060834 | 0.011453 | -0.035664 | 0.022463 | -0.076533 | 0.020999 | -0.002231 | 0.003946 | 0.005798 | 0.007729 | -0.001432 | 0.007219 | 28.213 | No |
| rs74149419 | 10 | 77044113 | C/G | -0.046960 | 0.009789 | 0.047704 | 0.019647 | 0.037213 | 0.018444 | -0.000565 | 0.003373 | -0.004895 | 0.006757 | 0.006172 | 0.006336 | 23.013 | No |
| rs2256413 | 10 | 78315334 | G/A | -0.049944 | 0.009348 | 0.045087 | 0.018763 | 0.005541 | 0.017296 | -0.003862 | 0.003223 | 0.002333 | 0.006471 | 0.006347 | 0.005948 | 28.545 | No |
| rs11606755 | 11 | 6295865 | C/T | 0.060151 | 0.013058 | -0.047980 | 0.025854 | -0.064892 | 0.023745 | -0.002834 | 0.004508 | 0.016825 | 0.008981 | -0.010087 | 0.008248 | 21.219 | No |
| rs117243820 | 13 | 43422758 | C/T | 0.165551 | 0.035247 | -0.106840 | 0.074993 | -0.219718 | 0.070704 | -0.001702 | 0.012131 | 0.049849 | 0.025883 | -0.056645 | 0.024235 | 22.061 | No |
| rs1470123 | 15 | 66990133 | G/C | 0.046288 | 0.009798 | -0.039530 | 0.019730 | -0.047979 | 0.017855 | 0.000345 | 0.003394 | 0.004959 | 0.006819 | -0.007434 | 0.006162 | 22.318 | No |

**Table S371:** $FEV_1$ → Morningness (13 SNPs, 2 at the stricter selection threshold)

| | | | | Exposure | | | | | | Outcome | | | | | | | |
|---|---|---|---|---|---|---|---|---|---|---|---|---|---|---|---|---|---|
| SNP | Chr | Position (bp) | EA/OA | $\hat{\gamma}_o$ | SE | $\hat{\gamma}_f$ | SE | $\hat{\gamma}_m$ | SE | $\hat{\beta}_o$ | SE | $\hat{\beta}_f$ | SE | $\hat{\beta}_m$ | SE | $F$ | Strict |
| rs7551672 | 1 | 237262184 | A/G | 0.089661 | 0.018755 | -0.128072 | 0.037181 | -0.040828 | 0.035211 | 0.020777 | 0.020307 | 0.000347 | 0.040473 | -0.028272 | 0.038318 | 22.855 | No |
| rs6546702 | 2 | 71743640 | C/T | -0.052493 | 0.011286 | 0.078685 | 0.022744 | 0.026947 | 0.020535 | -0.002681 | 0.012238 | -0.005531 | 0.024665 | 0.020950 | 0.022276 | 21.633 | No |
| rs79262587 | 2 | 163230011 | C/T | 0.207652 | 0.044659 | -0.103347 | 0.089282 | -0.289636 | 0.086646 | -0.037348 | 0.047637 | 0.016476 | 0.096327 | 0.069465 | 0.093426 | 21.620 | No |
| rs56748382 | 3 | 178813303 | A/G | -0.083477 | 0.017399 | 0.070332 | 0.036397 | 0.079683 | 0.034033 | -0.005660 | 0.018836 | 0.012873 | 0.039460 | -0.008198 | 0.037005 | 23.019 | No |
| rs72671870 | 4 | 106659345 | A/C | 0.107183 | 0.018458 | 0.003814 | 0.036679 | -0.099373 | 0.033911 | -0.018821 | 0.020004 | -0.001755 | 0.039676 | 0.034560 | 0.036825 | 33.720 | Yes |
| rs9273873 | 6 | 32629650 | C/T | -0.060706 | 0.010963 | 0.043742 | 0.021959 | 0.020026 | 0.020077 | -0.000347 | 0.011901 | -0.022002 | 0.023873 | 0.033363 | 0.021823 | 30.662 | Yes |
| rs9376478 | 6 | 140204777 | A/G | -0.052314 | 0.011362 | 0.059586 | 0.022874 | 0.010241 | 0.021034 | -0.029810 | 0.012334 | 0.001321 | 0.024919 | 0.044541 | 0.022918 | 21.200 | No |
| rs17352471 | 7 | 75233647 | A/C | 0.060834 | 0.011453 | -0.035664 | 0.022463 | -0.076533 | 0.020999 | 0.006700 | 0.012419 | -0.002313 | 0.024412 | 0.000746 | 0.022781 | 28.213 | No |
| rs74149419 | 10 | 77044113 | C/G | -0.046960 | 0.009789 | 0.047704 | 0.019647 | 0.037213 | 0.018444 | 0.006160 | 0.010614 | 0.010517 | 0.021325 | -0.025229 | 0.020015 | 23.013 | No |
| rs2256413 | 10 | 78315334 | G/A | -0.049944 | 0.009348 | 0.045087 | 0.018763 | 0.005541 | 0.017296 | 0.007723 | 0.010133 | -0.017857 | 0.020361 | 0.011617 | 0.018761 | 28.545 | No |
| rs11606755 | 11 | 6295865 | C/T | 0.060151 | 0.013058 | -0.047980 | 0.025854 | -0.064892 | 0.023745 | 0.018806 | 0.014150 | -0.004280 | 0.028168 | -0.034303 | 0.025863 | 21.219 | No |
| rs117243820 | 13 | 43422758 | C/T | 0.165551 | 0.035247 | -0.106840 | 0.074993 | -0.219718 | 0.070704 | 0.027383 | 0.038050 | -0.225461 | 0.081723 | 0.173442 | 0.076535 | 22.061 | No |
| rs1470123 | 15 | 66990133 | G/C | 0.046288 | 0.009798 | -0.039530 | 0.019730 | -0.047979 | 0.017855 | 0.024073 | 0.010654 | -0.018030 | 0.021448 | -0.030864 | 0.019389 | 22.318 | No |

**Table S372:** $\text{FEV}_1 \rightarrow$ Myopia (13 SNPs, 2 at the stricter selection threshold)

| | | | | Exposure | | | | | | Outcome | | | | | | | |
|---|---|---|---|---|---|---|---|---|---|---|---|---|---|---|---|---|---|
| SNP | Chr | Position (bp) | EA/OA | $\hat{\gamma}_o$ | SE | $\hat{\gamma}_f$ | SE | $\hat{\gamma}_m$ | SE | $\hat{\beta}_o$ | SE | $\hat{\beta}_f$ | SE | $\hat{\beta}_m$ | SE | $F$ | Strict |
| rs7551672 | 1 | 237262184 | A/G | 0.089661 | 0.018755 | -0.128072 | 0.037181 | -0.040828 | 0.035211 | -0.017377 | 0.015431 | 0.026719 | 0.026466 | 0.000622 | 0.024970 | 22.855 | No |
| rs6546702 | 2 | 71743640 | C/T | -0.052493 | 0.011286 | 0.078685 | 0.022744 | 0.026947 | 0.020535 | -0.010420 | 0.009115 | 0.016860 | 0.016171 | 0.006429 | 0.014203 | 21.633 | No |
| rs79262587 | 2 | 163230011 | C/T | 0.207652 | 0.044659 | -0.103347 | 0.089282 | -0.289636 | 0.086646 | -0.012897 | 0.035800 | 0.023592 | 0.062416 | 0.023304 | 0.059670 | 21.620 | No |
| rs56748382 | 3 | 178813303 | A/G | -0.083477 | 0.017399 | 0.070332 | 0.036397 | 0.079683 | 0.034033 | -0.001390 | 0.013990 | 0.019085 | 0.025232 | -0.025541 | 0.023317 | 23.019 | No |
| rs72671870 | 4 | 106659345 | A/C | 0.107183 | 0.018458 | 0.003814 | 0.036679 | -0.099373 | 0.033911 | 0.007252 | 0.015153 | -0.034615 | 0.025776 | 0.027908 | 0.024318 | 33.720 | Yes |
| rs9273873 | 6 | 32629650 | C/T | -0.060706 | 0.010963 | 0.043742 | 0.021959 | 0.020026 | 0.020077 | 0.010197 | 0.008828 | 0.002216 | 0.015657 | -0.013293 | 0.014082 | 30.662 | Yes |
| rs9376478 | 6 | 140204777 | A/G | -0.052314 | 0.011362 | 0.059586 | 0.022874 | 0.010241 | 0.021034 | 0.021326 | 0.009029 | -0.024397 | 0.016051 | -0.014642 | 0.014521 | 21.200 | No |
| rs17352471 | 7 | 75233647 | A/C | 0.060834 | 0.011453 | -0.035664 | 0.022463 | -0.076533 | 0.020999 | -0.001033 | 0.009228 | -0.020444 | 0.016205 | 0.022095 | 0.014912 | 28.213 | No |
| rs74149419 | 10 | 77044113 | C/G | -0.046960 | 0.009789 | 0.047704 | 0.019647 | 0.037213 | 0.018444 | 0.014771 | 0.007868 | -0.017397 | 0.013855 | -0.009289 | 0.012970 | 23.013 | No |
| rs2256413 | 10 | 78315334 | G/A | -0.049944 | 0.009348 | 0.045087 | 0.018763 | 0.005541 | 0.017296 | -0.009241 | 0.007502 | -0.008175 | 0.013332 | 0.017100 | 0.012031 | 28.545 | No |
| rs11606755 | 11 | 6295865 | C/T | 0.060151 | 0.013058 | -0.047980 | 0.025854 | -0.064892 | 0.023745 | -0.013751 | 0.010422 | 0.018669 | 0.018460 | 0.009083 | 0.016848 | 21.219 | No |
| rs117243820 | 13 | 43422758 | C/T | 0.165551 | 0.035247 | -0.106840 | 0.074993 | -0.219718 | 0.070704 | -0.027811 | 0.028178 | 0.019701 | 0.052538 | 0.043762 | 0.048324 | 22.061 | No |
| rs1470123 | 15 | 66990133 | G/C | 0.046288 | 0.009798 | -0.039530 | 0.019730 | -0.047979 | 0.017855 | -0.012306 | 0.007903 | 0.015789 | 0.014157 | 0.016149 | 0.012526 | 22.318 | No |

**Table S373:** $\text{FEV}_1 \rightarrow$ Neuroticism (13 SNPs, 2 at the stricter selection threshold)

| | | | | Exposure | | | | | | Outcome | | | | | | | |
|---|---|---|---|---|---|---|---|---|---|---|---|---|---|---|---|---|---|
| SNP | Chr | Position (bp) | EA/OA | $\hat{\gamma}_o$ | SE | $\hat{\gamma}_f$ | SE | $\hat{\gamma}_m$ | SE | $\hat{\beta}_o$ | SE | $\hat{\beta}_f$ | SE | $\hat{\beta}_m$ | SE | $F$ | Strict |
| rs7551672 | 1 | 237262184 | A/G | 0.089661 | 0.018755 | -0.128072 | 0.037181 | -0.040828 | 0.035211 | -0.001520 | 0.022499 | -0.032739 | 0.043848 | 0.041662 | 0.041583 | 22.855 | No |
| rs6546702 | 2 | 71743640 | C/T | -0.052493 | 0.011286 | 0.078685 | 0.022744 | 0.026947 | 0.020535 | 0.005400 | 0.013541 | 0.052673 | 0.026909 | -0.060965 | 0.024299 | 21.633 | No |
| rs79262587 | 2 | 163230011 | C/T | 0.207652 | 0.044659 | -0.103347 | 0.089282 | -0.289636 | 0.086646 | 0.021933 | 0.051757 | 0.035823 | 0.105086 | -0.071304 | 0.100610 | 21.620 | No |
| rs56748382 | 3 | 178813303 | A/G | -0.083477 | 0.017399 | 0.070332 | 0.036397 | 0.079683 | 0.034033 | -0.009621 | 0.020785 | 0.020928 | 0.042900 | 0.009200 | 0.040255 | 23.019 | No |
| rs72671870 | 4 | 106659345 | A/C | 0.107183 | 0.018458 | 0.003814 | 0.036679 | -0.099373 | 0.033911 | 0.018031 | 0.021904 | -0.034205 | 0.042734 | -0.007278 | 0.039700 | 33.720 | Yes |
| rs9273873 | 6 | 32629650 | C/T | -0.060706 | 0.010963 | 0.043742 | 0.021959 | 0.020026 | 0.020077 | -0.026046 | 0.013137 | 0.035845 | 0.026100 | -0.001076 | 0.023760 | 30.662 | Yes |
| rs9376478 | 6 | 140204777 | A/G | -0.052314 | 0.011362 | 0.059586 | 0.022874 | 0.010241 | 0.021034 | -0.024004 | 0.013578 | 0.014053 | 0.027200 | 0.017753 | 0.024881 | 21.200 | No |
| rs17352471 | 7 | 75233647 | A/C | 0.060834 | 0.011453 | -0.035664 | 0.022463 | -0.076533 | 0.020999 | 0.001924 | 0.013652 | 0.035394 | 0.026663 | -0.034025 | 0.024849 | 28.213 | No |
| rs74149419 | 10 | 77044113 | C/G | -0.046960 | 0.009789 | 0.047704 | 0.019647 | 0.037213 | 0.018444 | -0.002704 | 0.011720 | 0.019072 | 0.023174 | -0.013348 | 0.021720 | 23.013 | No |
| rs2256413 | 10 | 78315334 | G/A | -0.049944 | 0.009348 | 0.045087 | 0.018763 | 0.005541 | 0.017296 | 0.013335 | 0.011222 | -0.019724 | 0.022147 | -0.003970 | 0.020335 | 28.545 | No |
| rs11606755 | 11 | 6295865 | C/T | 0.060151 | 0.013058 | -0.047980 | 0.025854 | -0.064892 | 0.023745 | 0.002579 | 0.015588 | -0.020249 | 0.030434 | 0.021979 | 0.027926 | 21.219 | No |
| rs117243820 | 13 | 43422758 | C/T | 0.165551 | 0.035247 | -0.106840 | 0.074993 | -0.219718 | 0.070704 | -0.063941 | 0.042829 | 0.163041 | 0.089934 | -0.086656 | 0.083883 | 22.061 | No |
| rs1470123 | 15 | 66990133 | G/C | 0.046288 | 0.009798 | -0.039530 | 0.019730 | -0.047979 | 0.017855 | -0.001051 | 0.011754 | -0.002810 | 0.023535 | 0.008481 | 0.021147 | 22.318 | No |

**Table S374:** $FEV_1 \rightarrow$ Non-HDL cholesterol (13 SNPs, 2 at the stricter selection threshold)

| | | | | Exposure | | | | | | Outcome | | | | | | | |
|---|---|---|---|---|---|---|---|---|---|---|---|---|---|---|---|---|---|
| SNP | Chr | Position (bp) | EA/OA | $\hat{\gamma}_o$ | SE | $\hat{\gamma}_f$ | SE | $\hat{\gamma}_m$ | SE | $\hat{\beta}_o$ | SE | $\hat{\beta}_f$ | SE | $\hat{\beta}_m$ | SE | $F$ | Strict |
| rs7551672 | 1 | 237262184 | A/G | 0.089661 | 0.018755 | -0.128072 | 0.037181 | -0.040828 | 0.035211 | -0.032817 | 0.020552 | -0.005196 | 0.041373 | 0.063151 | 0.039078 | 22.855 | No |
| rs6546702 | 2 | 71743640 | C/T | -0.052493 | 0.011286 | 0.078685 | 0.022744 | 0.026947 | 0.020535 | 0.009434 | 0.012303 | -0.004034 | 0.024999 | -0.011756 | 0.022605 | 21.633 | No |
| rs79262587 | 2 | 163230011 | C/T | 0.207652 | 0.044659 | -0.103347 | 0.089282 | -0.289636 | 0.086646 | 0.039387 | 0.047649 | -0.098112 | 0.095522 | 0.039448 | 0.093224 | 21.620 | No |
| rs56748382 | 3 | 178813303 | A/G | -0.083477 | 0.017399 | 0.070332 | 0.036397 | 0.079683 | 0.034033 | -0.013440 | 0.019077 | -0.006073 | 0.040135 | 0.034922 | 0.037599 | 23.019 | No |
| rs72671870 | 4 | 106659345 | A/C | 0.107183 | 0.018458 | 0.003814 | 0.036679 | -0.099373 | 0.033911 | 0.006396 | 0.020243 | -0.038535 | 0.040159 | 0.030193 | 0.037235 | 33.720 | Yes |
| rs9273873 | 6 | 32629650 | C/T | -0.060706 | 0.010963 | 0.043742 | 0.021959 | 0.020026 | 0.020077 | -0.014908 | 0.011984 | -0.019031 | 0.024178 | 0.011239 | 0.022175 | 30.662 | Yes |
| rs9376478 | 6 | 140204777 | A/G | -0.052314 | 0.011362 | 0.059586 | 0.022874 | 0.010241 | 0.021034 | -0.000673 | 0.012434 | -0.019221 | 0.025237 | 0.024999 | 0.023276 | 21.200 | No |
| rs17352471 | 7 | 75233647 | A/C | 0.060834 | 0.011453 | -0.035664 | 0.022463 | -0.076533 | 0.020999 | 0.003176 | 0.012588 | 0.015520 | 0.024794 | -0.025225 | 0.023144 | 28.213 | No |
| rs74149419 | 10 | 77044113 | C/G | -0.046960 | 0.009789 | 0.047704 | 0.019647 | 0.037213 | 0.018444 | 0.007316 | 0.010740 | -0.007569 | 0.021660 | -0.003266 | 0.020362 | 23.013 | No |
| rs2256413 | 10 | 78315334 | G/A | -0.049944 | 0.009348 | 0.045087 | 0.018763 | 0.005541 | 0.017296 | 0.007835 | 0.010244 | 0.005870 | 0.020659 | -0.024587 | 0.019032 | 28.545 | No |
| rs11606755 | 11 | 6295865 | C/T | 0.060151 | 0.013058 | -0.047980 | 0.025854 | -0.064892 | 0.023745 | -0.008913 | 0.014273 | 0.006554 | 0.028679 | 0.004952 | 0.026344 | 21.219 | No |
| rs117243820 | 13 | 43422758 | C/T | 0.165551 | 0.035247 | -0.106840 | 0.074993 | -0.219718 | 0.070704 | -0.044766 | 0.038853 | -0.033948 | 0.082767 | 0.109251 | 0.077327 | 22.061 | No |
| rs1470123 | 15 | 66990133 | G/C | 0.046288 | 0.009798 | -0.039530 | 0.019730 | -0.047979 | 0.017855 | -0.004363 | 0.010706 | 0.012228 | 0.021699 | -0.007947 | 0.019683 | 22.318 | No |

**Table S375:** $FEV_1 \rightarrow$ Number of children (13 SNPs, 2 at the stricter selection threshold)

| | | | | Exposure | | | | | | Outcome | | | | | | | |
|---|---|---|---|---|---|---|---|---|---|---|---|---|---|---|---|---|---|
| SNP | Chr | Position (bp) | EA/OA | $\hat{\gamma}_o$ | SE | $\hat{\gamma}_f$ | SE | $\hat{\gamma}_m$ | SE | $\hat{\beta}_o$ | SE | $\hat{\beta}_f$ | SE | $\hat{\beta}_m$ | SE | $F$ | Strict |
| rs7551672 | 1 | 237262184 | A/G | 0.089661 | 0.018755 | -0.128072 | 0.037181 | -0.040828 | 0.035211 | -0.007156 | 0.020103 | 0.029802 | 0.040109 | -0.018936 | 0.037973 | 22.855 | No |
| rs6546702 | 2 | 71743640 | C/T | -0.052493 | 0.011286 | 0.078685 | 0.022744 | 0.026947 | 0.020535 | 0.011556 | 0.012114 | -0.009388 | 0.024457 | -0.012487 | 0.022091 | 21.633 | No |
| rs79262587 | 2 | 163230011 | C/T | 0.207652 | 0.044659 | -0.103347 | 0.089282 | -0.289636 | 0.086646 | -0.001048 | 0.047074 | 0.087734 | 0.095362 | -0.108559 | 0.092494 | 21.620 | No |
| rs56748382 | 3 | 178813303 | A/G | -0.083477 | 0.017399 | 0.070332 | 0.036397 | 0.079683 | 0.034033 | 0.003232 | 0.018650 | -0.004606 | 0.039104 | 0.002993 | 0.036670 | 23.019 | No |
| rs72671870 | 4 | 106659345 | A/C | 0.107183 | 0.018458 | 0.003814 | 0.036679 | -0.099373 | 0.033911 | 0.011720 | 0.019815 | 0.022705 | 0.039306 | -0.044564 | 0.036463 | 33.720 | Yes |
| rs9273873 | 6 | 32629650 | C/T | -0.060706 | 0.010963 | 0.043742 | 0.021959 | 0.020026 | 0.020077 | -0.018528 | 0.011778 | 0.026543 | 0.023657 | 0.015223 | 0.021626 | 30.662 | Yes |
| rs9376478 | 6 | 140204777 | A/G | -0.052314 | 0.011362 | 0.059586 | 0.022874 | 0.010241 | 0.021034 | -0.000868 | 0.012209 | -0.016305 | 0.024703 | 0.013696 | 0.022720 | 21.200 | No |
| rs17352471 | 7 | 75233647 | A/C | 0.060834 | 0.011453 | -0.035664 | 0.022463 | -0.076533 | 0.020999 | -0.017375 | 0.012295 | 0.041904 | 0.024193 | -0.012829 | 0.022575 | 28.213 | No |
| rs74149419 | 10 | 77044113 | C/G | -0.046960 | 0.009789 | 0.047704 | 0.019647 | 0.037213 | 0.018444 | 0.001023 | 0.010510 | 0.011476 | 0.021129 | -0.022309 | 0.019831 | 23.013 | No |
| rs2256413 | 10 | 78315334 | G/A | -0.049944 | 0.009348 | 0.045087 | 0.018763 | 0.005541 | 0.017296 | -0.022210 | 0.010032 | 0.020562 | 0.020183 | 0.015271 | 0.018606 | 28.545 | No |
| rs11606755 | 11 | 6295865 | C/T | 0.060151 | 0.013058 | -0.047980 | 0.025854 | -0.064892 | 0.023745 | -0.009783 | 0.014007 | -0.021859 | 0.027925 | 0.043284 | 0.025655 | 21.219 | No |
| rs117243820 | 13 | 43422758 | C/T | 0.165551 | 0.035247 | -0.106840 | 0.074993 | -0.219718 | 0.070704 | -0.007481 | 0.037713 | -0.079817 | 0.080980 | 0.077065 | 0.075829 | 22.061 | No |
| rs1470123 | 15 | 66990133 | G/C | 0.046288 | 0.009798 | -0.039530 | 0.019730 | -0.047979 | 0.017855 | 0.006243 | 0.010543 | 0.008766 | 0.021240 | -0.020444 | 0.019203 | 22.318 | No |

**Table S376:** $FEV_1$ → Self-rated health (13 SNPs, 2 at the stricter selection threshold)

| | | | | Exposure | | | | | | Outcome | | | | | | | |
|---|---|---|---|---|---|---|---|---|---|---|---|---|---|---|---|---|---|
| SNP | Chr | Position (bp) | EA/OA | $\hat{\gamma}_o$ | SE | $\hat{\gamma}_f$ | SE | $\hat{\gamma}_m$ | SE | $\hat{\beta}_o$ | SE | $\hat{\beta}_f$ | SE | $\hat{\beta}_m$ | SE | $F$ | Strict |
| rs7551672 | 1 | 237262184 | A/G | 0.089661 | 0.018755 | -0.128072 | 0.037181 | -0.040828 | 0.035211 | 0.013094 | 0.020205 | -0.007930 | 0.040247 | -0.014759 | 0.038129 | 22.855 | No |
| rs6546702 | 2 | 71743640 | C/T | -0.052493 | 0.011286 | 0.078685 | 0.022744 | 0.026947 | 0.020535 | -0.019456 | 0.012158 | -0.019251 | 0.024516 | 0.060108 | 0.022162 | 21.633 | No |
| rs79262587 | 2 | 163230011 | C/T | 0.207652 | 0.044659 | -0.103347 | 0.089282 | -0.289636 | 0.086646 | 0.032872 | 0.047316 | 0.070637 | 0.095649 | -0.120363 | 0.092790 | 21.620 | No |
| rs56748382 | 3 | 178813303 | A/G | -0.083477 | 0.017399 | 0.070332 | 0.036397 | 0.079683 | 0.034033 | -0.038750 | 0.018752 | -0.006209 | 0.039263 | 0.055419 | 0.036820 | 23.019 | No |
| rs72671870 | 4 | 106659345 | A/C | 0.107183 | 0.018458 | 0.003814 | 0.036679 | -0.099373 | 0.033911 | 0.026547 | 0.019897 | 0.015090 | 0.039429 | -0.078974 | 0.036574 | 33.720 | Yes |
| rs9273873 | 6 | 32629650 | C/T | -0.060706 | 0.010963 | 0.043742 | 0.021959 | 0.020026 | 0.020077 | 0.004636 | 0.011828 | -0.004233 | 0.023732 | 0.003816 | 0.021704 | 30.662 | Yes |
| rs9376478 | 6 | 140204777 | A/G | -0.052314 | 0.011362 | 0.059586 | 0.022874 | 0.010241 | 0.021034 | 0.004280 | 0.012257 | 0.019288 | 0.024761 | -0.018371 | 0.022782 | 21.200 | No |
| rs17352471 | 7 | 75233647 | A/C | 0.060834 | 0.011453 | -0.035664 | 0.022463 | -0.076533 | 0.020999 | -0.017396 | 0.012353 | 0.023391 | 0.024274 | 0.016545 | 0.022664 | 28.213 | No |
| rs74149419 | 10 | 77044113 | C/G | -0.046960 | 0.009789 | 0.047704 | 0.019647 | 0.037213 | 0.018444 | -0.014895 | 0.010565 | 0.010217 | 0.021205 | 0.014799 | 0.019904 | 23.013 | No |
| rs2256413 | 10 | 78315334 | G/A | -0.049944 | 0.009348 | 0.045087 | 0.018763 | 0.005541 | 0.017296 | -0.014402 | 0.010078 | 0.022230 | 0.020248 | 0.001270 | 0.018661 | 28.545 | No |
| rs11606755 | 11 | 6295865 | C/T | 0.060151 | 0.013058 | -0.047980 | 0.025854 | -0.064892 | 0.023745 | -0.010782 | 0.014074 | -0.007849 | 0.028002 | 0.022816 | 0.025723 | 21.219 | No |
| rs117243820 | 13 | 43422758 | C/T | 0.165551 | 0.035247 | -0.106840 | 0.074993 | -0.219718 | 0.070704 | 0.017517 | 0.037821 | 0.019731 | 0.081299 | -0.041949 | 0.076137 | 22.061 | No |
| rs1470123 | 15 | 66990133 | G/C | 0.046288 | 0.009798 | -0.039530 | 0.019730 | -0.047979 | 0.017855 | 0.007742 | 0.010577 | -0.006632 | 0.021303 | -0.011878 | 0.019268 | 22.318 | No |

**Table S377:** $FEV_1$ → Subjective well-being (13 SNPs, 2 at the stricter selection threshold)

| | | | | Exposure | | | | | | Outcome | | | | | | | |
|---|---|---|---|---|---|---|---|---|---|---|---|---|---|---|---|---|---|
| SNP | Chr | Position (bp) | EA/OA | $\hat{\gamma}_o$ | SE | $\hat{\gamma}_f$ | SE | $\hat{\gamma}_m$ | SE | $\hat{\beta}_o$ | SE | $\hat{\beta}_f$ | SE | $\hat{\beta}_m$ | SE | $F$ | Strict |
| rs7551672 | 1 | 237262184 | A/G | 0.089661 | 0.018755 | -0.128072 | 0.037181 | -0.040828 | 0.035211 | 0.034508 | 0.033010 | -0.024368 | 0.062771 | -0.057417 | 0.060002 | 22.855 | No |
| rs6546702 | 2 | 71743640 | C/T | -0.052493 | 0.011286 | 0.078685 | 0.022744 | 0.026947 | 0.020535 | 0.002587 | 0.019498 | -0.038292 | 0.039292 | 0.047352 | 0.035790 | 21.633 | No |
| rs79262587 | 2 | 163230011 | C/T | 0.207652 | 0.044659 | -0.103347 | 0.089282 | -0.289636 | 0.086646 | -0.043550 | 0.076530 | 0.221529 | 0.145107 | -0.178384 | 0.143861 | 21.620 | No |
| rs56748382 | 3 | 178813303 | A/G | -0.083477 | 0.017399 | 0.070332 | 0.036397 | 0.079683 | 0.034033 | 0.018445 | 0.029963 | -0.086028 | 0.061851 | 0.046468 | 0.059503 | 23.019 | No |
| rs72671870 | 4 | 106659345 | A/C | 0.107183 | 0.018458 | 0.003814 | 0.036679 | -0.099373 | 0.033911 | -0.044237 | 0.032368 | -0.062940 | 0.062348 | 0.127443 | 0.058864 | 33.720 | Yes |
| rs9273873 | 6 | 32629650 | C/T | -0.060706 | 0.010963 | 0.043742 | 0.021959 | 0.020026 | 0.020077 | 0.006721 | 0.019195 | 0.073050 | 0.037481 | -0.054287 | 0.034303 | 30.662 | Yes |
| rs9376478 | 6 | 140204777 | A/G | -0.052314 | 0.011362 | 0.059586 | 0.022874 | 0.010241 | 0.021034 | -0.019432 | 0.019529 | 0.024315 | 0.038700 | 0.024633 | 0.036160 | 21.200 | No |
| rs17352471 | 7 | 75233647 | A/C | 0.060834 | 0.011453 | -0.035664 | 0.022463 | -0.076533 | 0.020999 | -0.052616 | 0.019879 | 0.055303 | 0.039192 | 0.056586 | 0.036748 | 28.213 | No |
| rs74149419 | 10 | 77044113 | C/G | -0.046960 | 0.009789 | 0.047704 | 0.019647 | 0.037213 | 0.018444 | -0.026869 | 0.016953 | 0.063630 | 0.033761 | -0.017149 | 0.032274 | 23.013 | No |
| rs2256413 | 10 | 78315334 | G/A | -0.049944 | 0.009348 | 0.045087 | 0.018763 | 0.005541 | 0.017296 | -0.031912 | 0.016117 | 0.007649 | 0.031837 | 0.046188 | 0.029587 | 28.545 | No |
| rs11606755 | 11 | 6295865 | C/T | 0.060151 | 0.013058 | -0.047980 | 0.025854 | -0.064892 | 0.023745 | 0.003177 | 0.022848 | -0.033334 | 0.044484 | 0.036385 | 0.041577 | 21.219 | No |
| rs117243820 | 13 | 43422758 | C/T | 0.165551 | 0.035247 | -0.106840 | 0.074993 | -0.219718 | 0.070704 | -0.031163 | 0.060181 | -0.110433 | 0.129275 | 0.197833 | 0.120197 | 22.061 | No |
| rs1470123 | 15 | 66990133 | G/C | 0.046288 | 0.009798 | -0.039530 | 0.019730 | -0.047979 | 0.017855 | -0.009246 | 0.017088 | 0.106211 | 0.033755 | -0.086781 | 0.031004 | 22.318 | No |

**Table S378:** $\text{FEV}_1 \rightarrow$ Systolic blood pressure (13 SNPs, 2 at the stricter selection threshold)

| | | | | Exposure | | | | | | Outcome | | | | | | | |
|---|---|---|---|---|---|---|---|---|---|---|---|---|---|---|---|---|---|
| SNP | Chr | Position (bp) | EA/OA | $\hat{\gamma}_o$ | SE | $\hat{\gamma}_f$ | SE | $\hat{\gamma}_m$ | SE | $\hat{\beta}_o$ | SE | $\hat{\beta}_f$ | SE | $\hat{\beta}_m$ | SE | $F$ | Strict |
| rs7551672 | 1 | 237262184 | A/G | 0.089661 | 0.018755 | -0.128072 | 0.037181 | -0.040828 | 0.035211 | 0.002209 | 0.020187 | 0.019553 | 0.040463 | -0.019067 | 0.038389 | 22.855 | No |
| rs6546702 | 2 | 71743640 | C/T | -0.052493 | 0.011286 | 0.078685 | 0.022744 | 0.026947 | 0.020535 | 0.002848 | 0.012113 | 0.007725 | 0.024640 | -0.011591 | 0.022301 | 21.633 | No |
| rs79262587 | 2 | 163230011 | C/T | 0.207652 | 0.044659 | -0.103347 | 0.089282 | -0.289636 | 0.086646 | 0.022439 | 0.047160 | -0.017583 | 0.095985 | -0.011157 | 0.093427 | 21.620 | No |
| rs56748382 | 3 | 178813303 | A/G | -0.083477 | 0.017399 | 0.070332 | 0.036397 | 0.079683 | 0.034033 | -0.012923 | 0.018775 | 0.081376 | 0.039440 | -0.034805 | 0.037052 | 23.019 | No |
| rs72671870 | 4 | 106659345 | A/C | 0.107183 | 0.018458 | 0.003814 | 0.036679 | -0.099373 | 0.033911 | 0.032174 | 0.019895 | 0.021323 | 0.039625 | -0.078706 | 0.036799 | 33.720 | Yes |
| rs9273873 | 6 | 32629650 | C/T | -0.060706 | 0.010963 | 0.043742 | 0.021959 | 0.020026 | 0.020077 | 0.000053 | 0.011786 | 0.021462 | 0.023820 | -0.036816 | 0.021816 | 30.662 | Yes |
| rs9376478 | 6 | 140204777 | A/G | -0.052314 | 0.011362 | 0.059586 | 0.022874 | 0.010241 | 0.021034 | -0.012273 | 0.012216 | 0.013269 | 0.024851 | 0.019996 | 0.022892 | 21.200 | No |
| rs17352471 | 7 | 75233647 | A/C | 0.060834 | 0.011453 | -0.035664 | 0.022463 | -0.076533 | 0.020999 | 0.001067 | 0.012366 | -0.003145 | 0.024432 | 0.011780 | 0.022815 | 28.213 | No |
| rs74149419 | 10 | 77044113 | C/G | -0.046960 | 0.009789 | 0.047704 | 0.019647 | 0.037213 | 0.018444 | 0.001937 | 0.010559 | 0.002728 | 0.021310 | -0.019285 | 0.020014 | 23.013 | No |
| rs2256413 | 10 | 78315334 | G/A | -0.049944 | 0.009348 | 0.045087 | 0.018763 | 0.005541 | 0.017296 | 0.002855 | 0.010066 | 0.012714 | 0.020351 | -0.019439 | 0.018761 | 28.545 | No |
| rs11606755 | 11 | 6295865 | C/T | 0.060151 | 0.013058 | -0.047980 | 0.025854 | -0.064892 | 0.023745 | 0.004400 | 0.014043 | -0.013135 | 0.028152 | -0.003063 | 0.025870 | 21.219 | No |
| rs117243820 | 13 | 43422758 | C/T | 0.165551 | 0.035247 | -0.106840 | 0.074993 | -0.219718 | 0.070704 | 0.027483 | 0.037945 | -0.075655 | 0.081674 | 0.047384 | 0.076637 | 22.061 | No |
| rs1470123 | 15 | 66990133 | G/C | 0.046288 | 0.009798 | -0.039530 | 0.019730 | -0.047979 | 0.017855 | 0.004580 | 0.010540 | 0.000701 | 0.021437 | -0.006035 | 0.019427 | 22.318 | No |

### Hay fever

**Table S379:** Hay fever → Age at first birth (11 SNPs, 0 at the stricter selection threshold)

| | | | | Exposure | | | | | | Outcome | | | | | | | |
|---|---|---|---|---|---|---|---|---|---|---|---|---|---|---|---|---|---|
| SNP | Chr | Position (bp) | EA/OA | $\hat{\gamma}_o$ | SE | $\hat{\gamma}_f$ | SE | $\hat{\gamma}_m$ | SE | $\hat{\beta}_o$ | SE | $\hat{\beta}_f$ | SE | $\hat{\beta}_m$ | SE | $F$ | Strict |
| rs58650454 | 1 | 241112599 | G/T | -0.050408 | 0.010681 | 0.069758 | 0.021260 | 0.034110 | 0.019605 | 0.015306 | 0.040964 | -0.087845 | 0.079125 | 0.055670 | 0.072071 | 22.273 | No |
| rs55820630 | 3 | 171679715 | T/G | -0.022608 | 0.004939 | 0.022246 | 0.010145 | 0.016729 | 0.009378 | 0.014918 | 0.018916 | -0.002853 | 0.039986 | -0.028587 | 0.036392 | 20.953 | No |
| rs13181346 | 5 | 65828056 | C/T | -0.023223 | 0.004730 | 0.005139 | 0.009635 | 0.034495 | 0.008816 | 0.011012 | 0.018158 | 0.004827 | 0.038145 | -0.001409 | 0.034550 | 24.105 | No |
| rs2021408 | 6 | 33046726 | C/T | -0.026939 | 0.005477 | 0.027612 | 0.011216 | 0.003442 | 0.010423 | 0.014181 | 0.020732 | -0.047929 | 0.043187 | -0.001304 | 0.040459 | 24.192 | No |
| rs12213593 | 6 | 152896250 | A/T | -0.024493 | 0.005030 | 0.029705 | 0.010253 | 0.019897 | 0.009450 | -0.001286 | 0.019245 | 0.028056 | 0.040756 | -0.035561 | 0.037406 | 23.711 | No |
| rs9791485 | 7 | 40253029 | G/A | -0.029601 | 0.006425 | 0.045383 | 0.013285 | 0.012453 | 0.012381 | 0.062551 | 0.024713 | -0.051304 | 0.052916 | -0.069060 | 0.049646 | 21.226 | No |
| rs17165948 | 7 | 93601541 | A/G | -0.039786 | 0.008686 | 0.014818 | 0.017750 | 0.062495 | 0.016322 | -0.014245 | 0.032813 | 0.078109 | 0.069540 | -0.042573 | 0.063369 | 20.981 | No |
| rs6943111 | 7 | 113621296 | T/C | 0.021327 | 0.004379 | -0.026678 | 0.008877 | -0.011893 | 0.008100 | -0.004895 | 0.016546 | 0.061995 | 0.034224 | -0.058034 | 0.031338 | 23.720 | No |
| rs112484790 | 9 | 9150522 | T/C | -0.069284 | 0.013921 | 0.073670 | 0.029669 | 0.066054 | 0.027477 | 0.072484 | 0.052992 | 0.062409 | 0.107481 | -0.182682 | 0.101053 | 24.770 | No |
| rs4791741 | 17 | 8612028 | A/G | -0.023562 | 0.004962 | 0.024768 | 0.010203 | 0.014357 | 0.009336 | 0.005825 | 0.018810 | 0.041200 | 0.040339 | -0.052765 | 0.036690 | 22.548 | No |
| rs140321351 | 17 | 26977569 | T/C | -0.051885 | 0.011055 | 0.030712 | 0.022369 | 0.067965 | 0.021214 | 0.017938 | 0.043007 | -0.026612 | 0.089439 | -0.031339 | 0.081298 | 22.028 | No |

**Table S380:** Hay fever → Age at menarche (11 SNPs, 0 at the stricter selection threshold)

| | | | | Exposure | | | | | | Outcome | | | | | | | |
|---|---|---|---|---|---|---|---|---|---|---|---|---|---|---|---|---|---|
| SNP | Chr | Position (bp) | EA/OA | $\hat{\gamma}_o$ | SE | $\hat{\gamma}_f$ | SE | $\hat{\gamma}_m$ | SE | $\hat{\beta}_o$ | SE | $\hat{\beta}_f$ | SE | $\hat{\beta}_m$ | SE | $F$ | Strict |
| rs58650454 | 1 | 241112599 | G/T | -0.050408 | 0.010681 | 0.069758 | 0.021260 | 0.034110 | 0.019605 | -0.044322 | 0.034798 | 0.044445 | 0.066246 | 0.007880 | 0.060792 | 22.273 | No |
| rs55820630 | 3 | 171679715 | T/G | -0.022608 | 0.004939 | 0.022246 | 0.010145 | 0.016729 | 0.009378 | 0.008253 | 0.016056 | -0.016663 | 0.032331 | 0.011345 | 0.029283 | 20.953 | No |
| rs13181346 | 5 | 65828056 | C/T | -0.023223 | 0.004730 | 0.005139 | 0.009635 | 0.034495 | 0.008816 | -0.005094 | 0.015505 | -0.001598 | 0.030455 | 0.007973 | 0.027359 | 24.105 | No |
| rs2021408 | 6 | 33046726 | C/T | -0.026939 | 0.005477 | 0.027612 | 0.011216 | 0.003442 | 0.010423 | -0.007622 | 0.017895 | 0.003660 | 0.035342 | 0.014572 | 0.032502 | 24.192 | No |
| rs12213593 | 6 | 152896250 | A/T | -0.024493 | 0.005030 | 0.029705 | 0.010253 | 0.019897 | 0.009450 | 0.015635 | 0.016458 | -0.022332 | 0.033130 | -0.011848 | 0.030114 | 23.711 | No |
| rs9791485 | 7 | 40253029 | G/A | -0.029601 | 0.006425 | 0.045383 | 0.013285 | 0.012453 | 0.012381 | -0.010404 | 0.021205 | 0.034236 | 0.042815 | -0.011535 | 0.039724 | 21.226 | No |
| rs17165948 | 7 | 93601541 | A/G | -0.039786 | 0.008686 | 0.014818 | 0.017750 | 0.062495 | 0.016322 | 0.027838 | 0.028206 | -0.034363 | 0.057207 | -0.012183 | 0.052247 | 20.981 | No |
| rs6943111 | 7 | 113621296 | T/C | 0.021327 | 0.004379 | -0.026678 | 0.008877 | -0.011893 | 0.008100 | 0.011601 | 0.014208 | -0.019671 | 0.028125 | -0.000391 | 0.025393 | 23.720 | No |
| rs112484790 | 9 | 9150522 | T/C | -0.069284 | 0.013921 | 0.073670 | 0.029669 | 0.066054 | 0.027477 | -0.013786 | 0.045347 | -0.005173 | 0.090103 | 0.040202 | 0.084053 | 24.770 | No |
| rs4791741 | 17 | 8612028 | A/G | -0.023562 | 0.004962 | 0.024768 | 0.010203 | 0.014357 | 0.009336 | 0.010993 | 0.016170 | -0.047169 | 0.032510 | 0.023306 | 0.029504 | 22.548 | No |
| rs140321351 | 17 | 26977569 | T/C | -0.051885 | 0.011055 | 0.030712 | 0.022369 | 0.067965 | 0.021214 | 0.077425 | 0.036339 | -0.049996 | 0.071834 | -0.088295 | 0.065890 | 22.028 | No |

**Table S381:** Hay fever → Asthma (11 SNPs, 0 at the stricter selection threshold)

| | | | | Exposure | | | | | | Outcome | | | | | | | |
|---|---|---|---|---|---|---|---|---|---|---|---|---|---|---|---|---|---|
| SNP | Chr | Position (bp) | EA/OA | $\hat{\gamma}_o$ | SE | $\hat{\gamma}_f$ | SE | $\hat{\gamma}_m$ | SE | $\hat{\beta}_o$ | SE | $\hat{\beta}_f$ | SE | $\hat{\beta}_m$ | SE | $F$ | Strict |
| rs58650454 | 1 | 241112599 | G/T | -0.050408 | 0.010681 | 0.069758 | 0.021260 | 0.034110 | 0.019605 | 0.002483 | 0.009881 | 0.007058 | 0.019170 | -0.014881 | 0.017700 | 22.273 | No |
| rs55820630 | 3 | 171679715 | T/G | -0.022608 | 0.004939 | 0.022246 | 0.010145 | 0.016729 | 0.009378 | -0.007900 | 0.004578 | 0.020324 | 0.009192 | -0.002842 | 0.008446 | 20.953 | No |
| rs13181346 | 5 | 65828056 | C/T | -0.023223 | 0.004730 | 0.005139 | 0.009635 | 0.034495 | 0.008816 | -0.006463 | 0.004370 | 0.004836 | 0.008737 | 0.006893 | 0.007948 | 24.105 | No |
| rs2021408 | 6 | 33046726 | C/T | -0.026939 | 0.005477 | 0.027612 | 0.011216 | 0.003442 | 0.010423 | -0.007064 | 0.005076 | 0.002217 | 0.010150 | 0.000590 | 0.009363 | 24.192 | No |
| rs12213593 | 6 | 152896250 | A/T | -0.024493 | 0.005030 | 0.029705 | 0.010253 | 0.019897 | 0.009450 | 0.000377 | 0.004651 | 0.011736 | 0.009297 | -0.010487 | 0.008529 | 23.711 | No |
| rs9791485 | 7 | 40253029 | G/A | -0.029601 | 0.006425 | 0.045383 | 0.013285 | 0.012453 | 0.012381 | -0.005229 | 0.005951 | 0.000764 | 0.012126 | 0.008470 | 0.011250 | 21.226 | No |
| rs17165948 | 7 | 93601541 | A/G | -0.039786 | 0.008686 | 0.014818 | 0.017750 | 0.062495 | 0.016322 | -0.014330 | 0.008042 | -0.000909 | 0.016124 | 0.026607 | 0.014745 | 20.981 | No |
| rs6943111 | 7 | 113621296 | T/C | 0.021327 | 0.004379 | -0.026678 | 0.008877 | -0.011893 | 0.008100 | 0.000787 | 0.004041 | -0.007883 | 0.008033 | 0.009502 | 0.007286 | 23.720 | No |
| rs112484790 | 9 | 9150522 | T/C | -0.069284 | 0.013921 | 0.073670 | 0.029669 | 0.066054 | 0.027477 | -0.027608 | 0.012823 | 0.071319 | 0.026492 | -0.012341 | 0.024637 | 24.770 | No |
| rs4791741 | 17 | 8612028 | A/G | -0.023562 | 0.004962 | 0.024768 | 0.010203 | 0.014357 | 0.009336 | -0.002307 | 0.004582 | -0.009779 | 0.009205 | 0.010617 | 0.008400 | 22.548 | No |
| rs140321351 | 17 | 26977569 | T/C | -0.051885 | 0.011055 | 0.030712 | 0.022369 | 0.067965 | 0.021214 | -0.010392 | 0.010200 | -0.005402 | 0.020288 | 0.025748 | 0.018963 | 22.028 | No |

**Table S382:** Hay fever → BMI (11 SNPs, 0 at the stricter selection threshold)

| | | | | Exposure | | | | | | Outcome | | | | | | | |
|---|---|---|---|---|---|---|---|---|---|---|---|---|---|---|---|---|---|
| SNP | Chr | Position (bp) | EA/OA | $\hat{\gamma}_o$ | SE | $\hat{\gamma}_f$ | SE | $\hat{\gamma}_m$ | SE | $\hat{\beta}_o$ | SE | $\hat{\beta}_f$ | SE | $\hat{\beta}_m$ | SE | $F$ | Strict |
| rs58650454 | 1 | 241112599 | G/T | -0.050408 | 0.010681 | 0.069758 | 0.021260 | 0.034110 | 0.019605 | -0.012837 | 0.025651 | -0.030015 | 0.050079 | 0.064401 | 0.046239 | 22.273 | No |
| rs55820630 | 3 | 171679715 | T/G | -0.022608 | 0.004939 | 0.022246 | 0.010145 | 0.016729 | 0.009378 | -0.002159 | 0.011815 | 0.021652 | 0.023974 | -0.016892 | 0.022098 | 20.953 | No |
| rs13181346 | 5 | 65828056 | C/T | -0.023223 | 0.004730 | 0.005139 | 0.009635 | 0.034495 | 0.008816 | -0.009718 | 0.011262 | -0.031949 | 0.022790 | 0.055624 | 0.020806 | 24.105 | No |
| rs2021408 | 6 | 33046726 | C/T | -0.026939 | 0.005477 | 0.027612 | 0.011216 | 0.003442 | 0.010423 | -0.010224 | 0.013123 | 0.037537 | 0.026488 | -0.002709 | 0.024475 | 24.192 | No |
| rs12213593 | 6 | 152896250 | A/T | -0.024493 | 0.005030 | 0.029705 | 0.010253 | 0.019897 | 0.009450 | 0.020044 | 0.012003 | -0.023953 | 0.024263 | -0.004349 | 0.022336 | 23.711 | No |
| rs9791485 | 7 | 40253029 | G/A | -0.029601 | 0.006425 | 0.045383 | 0.013285 | 0.012453 | 0.012381 | 0.003697 | 0.015480 | 0.003242 | 0.031707 | -0.010074 | 0.029468 | 21.226 | No |
| rs17165948 | 7 | 93601541 | A/G | -0.039786 | 0.008686 | 0.014818 | 0.017750 | 0.062495 | 0.016322 | -0.023500 | 0.020889 | 0.033363 | 0.042201 | 0.020528 | 0.038670 | 20.981 | No |
| rs6943111 | 7 | 113621296 | T/C | 0.021327 | 0.004379 | -0.026678 | 0.008877 | -0.011893 | 0.008100 | 0.015515 | 0.010414 | -0.000136 | 0.020970 | -0.009476 | 0.019076 | 23.720 | No |
| rs112484790 | 9 | 9150522 | T/C | -0.069284 | 0.013921 | 0.073670 | 0.029669 | 0.066054 | 0.027477 | -0.056075 | 0.033306 | 0.051992 | 0.068917 | 0.046366 | 0.064351 | 24.770 | No |
| rs4791741 | 17 | 8612028 | A/G | -0.023562 | 0.004962 | 0.024768 | 0.010203 | 0.014357 | 0.009336 | 0.007559 | 0.011814 | 0.019857 | 0.023972 | -0.025136 | 0.021919 | 22.548 | No |
| rs140321351 | 17 | 26977569 | T/C | -0.051885 | 0.011055 | 0.030712 | 0.022369 | 0.067965 | 0.021214 | -0.044302 | 0.026533 | 0.097052 | 0.052987 | -0.008102 | 0.049563 | 22.028 | No |

**Table S383:** Hay fever → Cigarettes per day (11 SNPs, 0 at the stricter selection threshold)

| | | | | Exposure | | | | | | Outcome | | | | | | | |
|---|---|---|---|---|---|---|---|---|---|---|---|---|---|---|---|---|---|
| SNP | Chr | Position (bp) | EA/OA | $\hat{\gamma}_o$ | SE | $\hat{\gamma}_f$ | SE | $\hat{\gamma}_m$ | SE | $\hat{\beta}_o$ | SE | $\hat{\beta}_f$ | SE | $\hat{\beta}_m$ | SE | $F$ | Strict |
| rs58650454 | 1 | 241112599 | G/T | -0.050408 | 0.010681 | 0.069758 | 0.021260 | 0.034110 | 0.019605 | -0.092536 | 0.049272 | 0.184909 | 0.098529 | 0.026458 | 0.090604 | 22.273 | No |
| rs55820630 | 3 | 171679715 | T/G | -0.022608 | 0.004939 | 0.022246 | 0.010145 | 0.016729 | 0.009378 | 0.027901 | 0.022050 | -0.055009 | 0.046394 | -0.004869 | 0.042384 | 20.953 | No |
| rs13181346 | 5 | 65828056 | C/T | -0.023223 | 0.004730 | 0.005139 | 0.009635 | 0.034495 | 0.008816 | 0.023972 | 0.021244 | -0.031196 | 0.045650 | -0.017849 | 0.041799 | 24.105 | No |
| rs2021408 | 6 | 33046726 | C/T | -0.026939 | 0.005477 | 0.027612 | 0.011216 | 0.003442 | 0.010423 | 0.014243 | 0.024477 | -0.004410 | 0.051734 | -0.015141 | 0.047782 | 24.192 | No |
| rs12213593 | 6 | 152896250 | A/T | -0.024493 | 0.005030 | 0.029705 | 0.010253 | 0.019897 | 0.009450 | -0.033995 | 0.022398 | 0.041655 | 0.047807 | 0.025323 | 0.043755 | 23.711 | No |
| rs9791485 | 7 | 40253029 | G/A | -0.029601 | 0.006425 | 0.045383 | 0.013285 | 0.012453 | 0.012381 | 0.054262 | 0.028590 | -0.016672 | 0.060621 | -0.093921 | 0.056598 | 21.226 | No |
| rs17165948 | 7 | 93601541 | A/G | -0.039786 | 0.008686 | 0.014818 | 0.017750 | 0.062495 | 0.016322 | -0.005328 | 0.039429 | -0.076643 | 0.086509 | 0.091194 | 0.079753 | 20.981 | No |
| rs6943111 | 7 | 113621296 | T/C | 0.021327 | 0.004379 | -0.026678 | 0.008877 | -0.011893 | 0.008100 | -0.018569 | 0.019530 | 0.028105 | 0.041515 | 0.019578 | 0.037660 | 23.720 | No |
| rs112484790 | 9 | 9150522 | T/C | -0.069284 | 0.013921 | 0.073670 | 0.029669 | 0.066054 | 0.027477 | 0.120372 | 0.061935 | -0.207932 | 0.131490 | -0.053642 | 0.117607 | 24.770 | No |
| rs4791741 | 17 | 8612028 | A/G | -0.023562 | 0.004962 | 0.024768 | 0.010203 | 0.014357 | 0.009336 | -0.017481 | 0.022023 | 0.036671 | 0.046318 | -0.003523 | 0.042287 | 22.548 | No |
| rs140321351 | 17 | 26977569 | T/C | -0.051885 | 0.011055 | 0.030712 | 0.022369 | 0.067965 | 0.021214 | 0.006638 | 0.050576 | 0.046113 | 0.101826 | -0.046855 | 0.094850 | 22.028 | No |

**Table S384:** Hay fever → Cognitive performance (11 SNPs, 0 at the stricter selection threshold)

| | | | | Exposure | | | | | | Outcome | | | | | | | |
|---|---|---|---|---|---|---|---|---|---|---|---|---|---|---|---|---|---|
| SNP | Chr | Position (bp) | EA/OA | $\hat{\gamma}_o$ | SE | $\hat{\gamma}_f$ | SE | $\hat{\gamma}_m$ | SE | $\hat{\beta}_o$ | SE | $\hat{\beta}_f$ | SE | $\hat{\beta}_m$ | SE | $F$ | Strict |
| rs58650454 | 1 | 241112599 | G/T | -0.050408 | 0.010681 | 0.069758 | 0.021260 | 0.034110 | 0.019605 | 0.006549 | 0.043118 | 0.045286 | 0.080851 | -0.057918 | 0.072884 | 22.273 | No |
| rs55820630 | 3 | 171679715 | T/G | -0.022608 | 0.004939 | 0.022246 | 0.010145 | 0.016729 | 0.009378 | -0.009634 | 0.019007 | -0.009973 | 0.037605 | 0.015853 | 0.034671 | 20.953 | No |
| rs13181346 | 5 | 65828056 | C/T | -0.023223 | 0.004730 | 0.005139 | 0.009635 | 0.034495 | 0.008816 | 0.030348 | 0.017967 | -0.048643 | 0.035282 | 0.016292 | 0.033044 | 24.105 | No |
| rs2021408 | 6 | 33046726 | C/T | -0.026939 | 0.005477 | 0.027612 | 0.011216 | 0.003442 | 0.010423 | -0.002859 | 0.021340 | -0.009727 | 0.042616 | 0.004615 | 0.039718 | 24.192 | No |
| rs12213593 | 6 | 152896250 | A/T | -0.024493 | 0.005030 | 0.029705 | 0.010253 | 0.019897 | 0.009450 | -0.025502 | 0.019342 | 0.013754 | 0.038439 | 0.030551 | 0.035770 | 23.711 | No |
| rs9791485 | 7 | 40253029 | G/A | -0.029601 | 0.006425 | 0.045383 | 0.013285 | 0.012453 | 0.012381 | -0.008168 | 0.024672 | 0.045298 | 0.048958 | -0.034523 | 0.046397 | 21.226 | No |
| rs17165948 | 7 | 93601541 | A/G | -0.039786 | 0.008686 | 0.014818 | 0.017750 | 0.062495 | 0.016322 | 0.055537 | 0.033679 | -0.034967 | 0.066115 | -0.061762 | 0.061175 | 20.981 | No |
| rs6943111 | 7 | 113621296 | T/C | 0.021327 | 0.004379 | -0.026678 | 0.008877 | -0.011893 | 0.008100 | 0.000005 | 0.016950 | 0.024230 | 0.033034 | -0.027415 | 0.030264 | 23.720 | No |
| rs112484790 | 9 | 9150522 | T/C | -0.069284 | 0.013921 | 0.073670 | 0.029669 | 0.066054 | 0.027477 | -0.032028 | 0.054244 | -0.039937 | 0.105635 | 0.095314 | 0.102343 | 24.770 | No |
| rs4791741 | 17 | 8612028 | A/G | -0.023562 | 0.004962 | 0.024768 | 0.010203 | 0.014357 | 0.009336 | -0.004542 | 0.018985 | 0.018483 | 0.038246 | -0.016505 | 0.035472 | 22.548 | No |
| rs140321351 | 17 | 26977569 | T/C | -0.051885 | 0.011055 | 0.030712 | 0.022369 | 0.067965 | 0.021214 | -0.035361 | 0.042495 | -0.084231 | 0.081706 | 0.130229 | 0.078132 | 22.028 | No |

**Table S385:** Hay fever → Depressive symptoms (11 SNPs, 0 at the stricter selection threshold)

| | | | | Exposure | | | | | | Outcome | | | | | | | |
|---|---|---|---|---|---|---|---|---|---|---|---|---|---|---|---|---|---|
| SNP | Chr | Position (bp) | EA/OA | $\hat{\gamma}_o$ | SE | $\hat{\gamma}_f$ | SE | $\hat{\gamma}_m$ | SE | $\hat{\beta}_o$ | SE | $\hat{\beta}_f$ | SE | $\hat{\beta}_m$ | SE | $F$ | Strict |
| rs58650454 | 1 | 241112599 | G/T | -0.050408 | 0.010681 | 0.069758 | 0.021260 | 0.034110 | 0.019605 | -0.030024 | 0.027428 | 0.110942 | 0.053015 | -0.046490 | 0.048773 | 22.273 | No |
| rs55820630 | 3 | 171679715 | T/G | -0.022608 | 0.004939 | 0.022246 | 0.010145 | 0.016729 | 0.009378 | 0.012586 | 0.012716 | -0.024495 | 0.025663 | 0.006254 | 0.023504 | 20.953 | No |
| rs13181346 | 5 | 65828056 | C/T | -0.023223 | 0.004730 | 0.005139 | 0.009635 | 0.034495 | 0.008816 | -0.001656 | 0.012155 | -0.014132 | 0.024268 | 0.013335 | 0.022108 | 24.105 | No |
| rs2021408 | 6 | 33046726 | C/T | -0.026939 | 0.005477 | 0.027612 | 0.011216 | 0.003442 | 0.010423 | 0.000036 | 0.014113 | 0.005212 | 0.028083 | 0.011294 | 0.025938 | 24.192 | No |
| rs12213593 | 6 | 152896250 | A/T | -0.024493 | 0.005030 | 0.029705 | 0.010253 | 0.019897 | 0.009450 | -0.022203 | 0.012930 | 0.023168 | 0.025947 | 0.020740 | 0.023792 | 23.711 | No |
| rs9791485 | 7 | 40253029 | G/A | -0.029601 | 0.006425 | 0.045383 | 0.013285 | 0.012453 | 0.012381 | 0.011542 | 0.016526 | -0.004729 | 0.033763 | -0.022134 | 0.031321 | 21.226 | No |
| rs17165948 | 7 | 93601541 | A/G | -0.039786 | 0.008686 | 0.014818 | 0.017750 | 0.062495 | 0.016322 | -0.038754 | 0.022354 | 0.008827 | 0.044823 | 0.070599 | 0.041030 | 20.981 | No |
| rs6943111 | 7 | 113621296 | T/C | 0.021327 | 0.004379 | -0.026678 | 0.008877 | -0.011893 | 0.008100 | 0.019503 | 0.011263 | -0.017349 | 0.022312 | -0.017665 | 0.020259 | 23.720 | No |
| rs112484790 | 9 | 9150522 | T/C | -0.069284 | 0.013921 | 0.073670 | 0.029669 | 0.066054 | 0.027477 | -0.006392 | 0.035644 | -0.010876 | 0.073154 | -0.012748 | 0.067966 | 24.770 | No |
| rs4791741 | 17 | 8612028 | A/G | -0.023562 | 0.004962 | 0.024768 | 0.010203 | 0.014357 | 0.009336 | 0.023790 | 0.012739 | -0.011497 | 0.025602 | -0.035148 | 0.023380 | 22.548 | No |
| rs140321351 | 17 | 26977569 | T/C | -0.051885 | 0.011055 | 0.030712 | 0.022369 | 0.067965 | 0.021214 | -0.006621 | 0.028372 | 0.060990 | 0.056143 | -0.036206 | 0.052683 | 22.028 | No |

**Table S386:** Hay fever → Diastolic blood pressure (11 SNPs, 0 at the stricter selection threshold)

| | | | | Exposure | | | | | | Outcome | | | | | | | |
|---|---|---|---|---|---|---|---|---|---|---|---|---|---|---|---|---|---|
| SNP | Chr | Position (bp) | EA/OA | $\hat{\gamma}_o$ | SE | $\hat{\gamma}_f$ | SE | $\hat{\gamma}_m$ | SE | $\hat{\beta}_o$ | SE | $\hat{\beta}_f$ | SE | $\hat{\beta}_m$ | SE | $F$ | Strict |
| rs58650454 | 1 | 241112599 | G/T | -0.050408 | 0.010681 | 0.069758 | 0.021260 | 0.034110 | 0.019605 | 0.050369 | 0.026469 | -0.126211 | 0.052132 | 0.054587 | 0.048281 | 22.273 | No |
| rs55820630 | 3 | 171679715 | T/G | -0.022608 | 0.004939 | 0.022246 | 0.010145 | 0.016729 | 0.009378 | 0.013141 | 0.012229 | 0.006890 | 0.024914 | -0.027799 | 0.022939 | 20.953 | No |
| rs13181346 | 5 | 65828056 | C/T | -0.023223 | 0.004730 | 0.005139 | 0.009635 | 0.034495 | 0.008816 | -0.010484 | 0.011674 | -0.007546 | 0.023618 | 0.024691 | 0.021529 | 24.105 | No |
| rs2021408 | 6 | 33046726 | C/T | -0.026939 | 0.005477 | 0.027612 | 0.011216 | 0.003442 | 0.010423 | 0.024012 | 0.013581 | 0.002970 | 0.027559 | -0.026233 | 0.025444 | 24.192 | No |
| rs12213593 | 6 | 152896250 | A/T | -0.024493 | 0.005030 | 0.029705 | 0.010253 | 0.019897 | 0.009450 | 0.017137 | 0.012432 | -0.027518 | 0.025171 | -0.004371 | 0.023158 | 23.711 | No |
| rs9791485 | 7 | 40253029 | G/A | -0.029601 | 0.006425 | 0.045383 | 0.013285 | 0.012453 | 0.012381 | -0.015587 | 0.015965 | 0.005796 | 0.032861 | 0.032808 | 0.030567 | 21.226 | No |
| rs17165948 | 7 | 93601541 | A/G | -0.039786 | 0.008686 | 0.014818 | 0.017750 | 0.062495 | 0.016322 | 0.030390 | 0.021582 | -0.002648 | 0.043643 | -0.051228 | 0.039991 | 20.981 | No |
| rs6943111 | 7 | 113621296 | T/C | 0.021327 | 0.004379 | -0.026678 | 0.008877 | -0.011893 | 0.008100 | 0.001962 | 0.010781 | -0.004055 | 0.021741 | 0.001621 | 0.019764 | 23.720 | No |
| rs112484790 | 9 | 9150522 | T/C | -0.069284 | 0.013921 | 0.073670 | 0.029669 | 0.066054 | 0.027477 | -0.039945 | 0.034514 | 0.096561 | 0.071847 | -0.028425 | 0.066978 | 24.770 | No |
| rs4791741 | 17 | 8612028 | A/G | -0.023562 | 0.004962 | 0.024768 | 0.010203 | 0.014357 | 0.009336 | 0.004167 | 0.012234 | 0.007336 | 0.024916 | -0.010477 | 0.022802 | 22.548 | No |
| rs140321351 | 17 | 26977569 | T/C | -0.051885 | 0.011055 | 0.030712 | 0.022369 | 0.067965 | 0.021214 | -0.001112 | 0.027424 | -0.008395 | 0.055090 | -0.005779 | 0.051553 | 22.028 | No |

**Table S387:** Hay fever $\rightarrow$ Drinks per week (11 SNPs, 0 at the stricter selection threshold)

| | | | | Exposure | | | | | | Outcome | | | | | | | |
|---|---|---|---|---|---|---|---|---|---|---|---|---|---|---|---|---|---|
| SNP | Chr | Position (bp) | EA/OA | $\hat{\gamma}_o$ | SE | $\hat{\gamma}_f$ | SE | $\hat{\gamma}_m$ | SE | $\hat{\beta}_o$ | SE | $\hat{\beta}_f$ | SE | $\hat{\beta}_m$ | SE | $F$ | Strict |
| rs58650454 | 1 | 241112599 | G/T | -0.050408 | 0.010681 | 0.069758 | 0.021260 | 0.034110 | 0.019605 | 0.090062 | 0.045930 | 0.005391 | 0.091146 | -0.181741 | 0.083783 | 22.273 | No |
| rs55820630 | 3 | 171679715 | T/G | -0.022608 | 0.004939 | 0.022246 | 0.010145 | 0.016729 | 0.009378 | -0.053610 | 0.021399 | 0.079603 | 0.043027 | 0.028149 | 0.039406 | 20.953 | No |
| rs13181346 | 5 | 65828056 | C/T | -0.023223 | 0.004730 | 0.005139 | 0.009635 | 0.034495 | 0.008816 | -0.002897 | 0.020557 | 0.076332 | 0.041095 | -0.059484 | 0.037557 | 24.105 | No |
| rs2021408 | 6 | 33046726 | C/T | -0.026939 | 0.005477 | 0.027612 | 0.011216 | 0.003442 | 0.010423 | -0.016645 | 0.023614 | 0.042663 | 0.046956 | -0.030986 | 0.043644 | 24.192 | No |
| rs12213593 | 6 | 152896250 | A/T | -0.024493 | 0.005030 | 0.029705 | 0.010253 | 0.019897 | 0.009450 | 0.004458 | 0.021769 | -0.014185 | 0.044958 | -0.001561 | 0.041052 | 23.711 | No |
| rs9791485 | 7 | 40253029 | G/A | -0.029601 | 0.006425 | 0.045383 | 0.013285 | 0.012453 | 0.012381 | 0.029030 | 0.027996 | -0.032456 | 0.056830 | -0.004398 | 0.052064 | 21.226 | No |
| rs17165948 | 7 | 93601541 | A/G | -0.039786 | 0.008686 | 0.014818 | 0.017750 | 0.062495 | 0.016322 | -0.005696 | 0.038604 | 0.064992 | 0.074509 | -0.052128 | 0.068598 | 20.981 | No |
| rs6943111 | 7 | 113621296 | T/C | 0.021327 | 0.004379 | -0.026678 | 0.008877 | -0.011893 | 0.008100 | -0.034159 | 0.019050 | 0.022844 | 0.037643 | 0.031848 | 0.034754 | 23.720 | No |
| rs112484790 | 9 | 9150522 | T/C | -0.069284 | 0.013921 | 0.073670 | 0.029669 | 0.066054 | 0.027477 | -0.099999 | 0.061688 | 0.179299 | 0.129671 | -0.006756 | 0.122484 | 24.770 | No |
| rs4791741 | 17 | 8612028 | A/G | -0.023562 | 0.004962 | 0.024768 | 0.010203 | 0.014357 | 0.009336 | 0.014971 | 0.021536 | 0.002917 | 0.044130 | -0.021309 | 0.040790 | 22.548 | No |
| rs140321351 | 17 | 26977569 | T/C | -0.051885 | 0.011055 | 0.030712 | 0.022369 | 0.067965 | 0.021214 | -0.065022 | 0.047571 | 0.014789 | 0.094557 | 0.105318 | 0.090476 | 22.028 | No |

**Table S388:** Hay fever $\rightarrow$ Eczema (11 SNPs, 0 at the stricter selection threshold)

| | | | | Exposure | | | | | | Outcome | | | | | | | |
|---|---|---|---|---|---|---|---|---|---|---|---|---|---|---|---|---|---|
| SNP | Chr | Position (bp) | EA/OA | $\hat{\gamma}_o$ | SE | $\hat{\gamma}_f$ | SE | $\hat{\gamma}_m$ | SE | $\hat{\beta}_o$ | SE | $\hat{\beta}_f$ | SE | $\hat{\beta}_m$ | SE | $F$ | Strict |
| rs58650454 | 1 | 241112599 | G/T | -0.050408 | 0.010681 | 0.069758 | 0.021260 | 0.034110 | 0.019605 | 0.000596 | 0.004911 | 0.003812 | 0.009500 | -0.008202 | 0.008831 | 22.273 | No |
| rs55820630 | 3 | 171679715 | T/G | -0.022608 | 0.004939 | 0.022246 | 0.010145 | 0.016729 | 0.009378 | -0.003706 | 0.002274 | 0.004280 | 0.004564 | 0.002484 | 0.004186 | 20.953 | No |
| rs13181346 | 5 | 65828056 | C/T | -0.023223 | 0.004730 | 0.005139 | 0.009635 | 0.034495 | 0.008816 | 0.001849 | 0.002171 | -0.002096 | 0.004344 | -0.002311 | 0.003950 | 24.105 | No |
| rs2021408 | 6 | 33046726 | C/T | -0.026939 | 0.005477 | 0.027612 | 0.011216 | 0.003442 | 0.010423 | 0.001849 | 0.002524 | -0.006199 | 0.005062 | 0.002626 | 0.004667 | 24.192 | No |
| rs12213593 | 6 | 152896250 | A/T | -0.024493 | 0.005030 | 0.029705 | 0.010253 | 0.019897 | 0.009450 | -0.000651 | 0.002309 | -0.003700 | 0.004609 | 0.005063 | 0.004221 | 23.711 | No |
| rs9791485 | 7 | 40253029 | G/A | -0.029601 | 0.006425 | 0.045383 | 0.013285 | 0.012453 | 0.012381 | 0.002190 | 0.002953 | -0.000967 | 0.006019 | -0.004167 | 0.005583 | 21.226 | No |
| rs17165948 | 7 | 93601541 | A/G | -0.039786 | 0.008686 | 0.014818 | 0.017750 | 0.062495 | 0.016322 | -0.014223 | 0.004007 | 0.020865 | 0.007983 | 0.005402 | 0.007270 | 20.981 | No |
| rs6943111 | 7 | 113621296 | T/C | 0.021327 | 0.004379 | -0.026678 | 0.008877 | -0.011893 | 0.008100 | -0.000753 | 0.002016 | 0.002981 | 0.003986 | -0.000716 | 0.003606 | 23.720 | No |
| rs112484790 | 9 | 9150522 | T/C | -0.069284 | 0.013921 | 0.073670 | 0.029669 | 0.066054 | 0.027477 | 0.002308 | 0.006344 | -0.003909 | 0.013056 | -0.000700 | 0.012122 | 24.770 | No |
| rs4791741 | 17 | 8612028 | A/G | -0.023562 | 0.004962 | 0.024768 | 0.010203 | 0.014357 | 0.009336 | -0.003389 | 0.002279 | 0.005356 | 0.004565 | 0.002015 | 0.004158 | 22.548 | No |
| rs140321351 | 17 | 26977569 | T/C | -0.051885 | 0.011055 | 0.030712 | 0.022369 | 0.067965 | 0.021214 | -0.004621 | 0.005099 | -0.014921 | 0.010078 | 0.023178 | 0.009477 | 22.028 | No |

**Table S389:** Hay fever $\rightarrow$ Educational attainment (11 SNPs, 0 at the stricter selection threshold)

| | | | | Exposure | | | | | | Outcome | | | | | | | |
|---|---|---|---|---|---|---|---|---|---|---|---|---|---|---|---|---|---|
| SNP | Chr | Position (bp) | EA/OA | $\hat{\gamma}_o$ | SE | $\hat{\gamma}_f$ | SE | $\hat{\gamma}_m$ | SE | $\hat{\beta}_o$ | SE | $\hat{\beta}_f$ | SE | $\hat{\beta}_m$ | SE | $F$ | Strict |
| rs58650454 | 1 | 241112599 | G/T | -0.050408 | 0.010681 | 0.069758 | 0.021260 | 0.034110 | 0.019605 | -0.059143 | 0.024277 | 0.041847 | 0.046968 | 0.058640 | 0.043634 | 22.273 | No |
| rs55820630 | 3 | 171679715 | T/G | -0.022608 | 0.004939 | 0.022246 | 0.010145 | 0.016729 | 0.009378 | -0.004870 | 0.011156 | 0.006798 | 0.022444 | -0.005986 | 0.020753 | 20.953 | No |
| rs13181346 | 5 | 65828056 | C/T | -0.023223 | 0.004730 | 0.005139 | 0.009635 | 0.034495 | 0.008816 | 0.010650 | 0.010642 | 0.014867 | 0.021314 | -0.023904 | 0.019499 | 24.105 | No |
| rs2021408 | 6 | 33046726 | C/T | -0.026939 | 0.005477 | 0.027612 | 0.011216 | 0.003442 | 0.010423 | -0.006664 | 0.012422 | 0.029816 | 0.024845 | -0.024395 | 0.022992 | 24.192 | No |
| rs12213593 | 6 | 152896250 | A/T | -0.024493 | 0.005030 | 0.029705 | 0.010253 | 0.019897 | 0.009450 | -0.016599 | 0.011348 | 0.019131 | 0.022728 | 0.006174 | 0.020962 | 23.711 | No |
| rs9791485 | 7 | 40253029 | G/A | -0.029601 | 0.006425 | 0.045383 | 0.013285 | 0.012453 | 0.012381 | -0.012837 | 0.014697 | 0.033896 | 0.029738 | -0.004998 | 0.027666 | 21.226 | No |
| rs17165948 | 7 | 93601541 | A/G | -0.039786 | 0.008686 | 0.014818 | 0.017750 | 0.062495 | 0.016322 | 0.021568 | 0.019828 | -0.011902 | 0.039426 | 0.000327 | 0.036217 | 20.981 | No |
| rs6943111 | 7 | 113621296 | T/C | 0.021327 | 0.004379 | -0.026678 | 0.008877 | -0.011893 | 0.008100 | -0.001479 | 0.009827 | 0.003308 | 0.019633 | -0.011693 | 0.017883 | 23.720 | No |
| rs112484790 | 9 | 9150522 | T/C | -0.069284 | 0.013921 | 0.073670 | 0.029669 | 0.066054 | 0.027477 | -0.032925 | 0.031705 | 0.041979 | 0.064807 | 0.035245 | 0.060419 | 24.770 | No |
| rs4791741 | 17 | 8612028 | A/G | -0.023562 | 0.004962 | 0.024768 | 0.010203 | 0.014357 | 0.009336 | 0.000309 | 0.011156 | 0.012194 | 0.022524 | -0.007646 | 0.020633 | 22.548 | No |
| rs140321351 | 17 | 26977569 | T/C | -0.051885 | 0.011055 | 0.030712 | 0.022369 | 0.067965 | 0.021214 | -0.048063 | 0.025134 | -0.075279 | 0.049752 | 0.143272 | 0.046632 | 22.028 | No |

**Table S390:** Hay fever $\rightarrow$ Ever smoked (11 SNPs, 0 at the stricter selection threshold)

| | | | | Exposure | | | | | | Outcome | | | | | | | |
|---|---|---|---|---|---|---|---|---|---|---|---|---|---|---|---|---|---|
| SNP | Chr | Position (bp) | EA/OA | $\hat{\gamma}_o$ | SE | $\hat{\gamma}_f$ | SE | $\hat{\gamma}_m$ | SE | $\hat{\beta}_o$ | SE | $\hat{\beta}_f$ | SE | $\hat{\beta}_m$ | SE | $F$ | Strict |
| rs58650454 | 1 | 241112599 | G/T | -0.050408 | 0.010681 | 0.069758 | 0.021260 | 0.034110 | 0.019605 | 0.001988 | 0.013030 | 0.013422 | 0.025526 | -0.012931 | 0.023543 | 22.273 | No |
| rs55820630 | 3 | 171679715 | T/G | -0.022608 | 0.004939 | 0.022246 | 0.010145 | 0.016729 | 0.009378 | 0.003369 | 0.006021 | -0.008740 | 0.012244 | 0.000043 | 0.011267 | 20.953 | No |
| rs13181346 | 5 | 65828056 | C/T | -0.023223 | 0.004730 | 0.005139 | 0.009635 | 0.034495 | 0.008816 | -0.001790 | 0.005743 | 0.001679 | 0.011632 | 0.003250 | 0.010599 | 24.105 | No |
| rs2021408 | 6 | 33046726 | C/T | -0.026939 | 0.005477 | 0.027612 | 0.011216 | 0.003442 | 0.010423 | -0.002868 | 0.006678 | -0.007522 | 0.013502 | 0.016013 | 0.012464 | 24.192 | No |
| rs12213593 | 6 | 152896250 | A/T | -0.024493 | 0.005030 | 0.029705 | 0.010253 | 0.019897 | 0.009450 | -0.002728 | 0.006117 | -0.000697 | 0.012395 | 0.006277 | 0.011391 | 23.711 | No |
| rs9791485 | 7 | 40253029 | G/A | -0.029601 | 0.006425 | 0.045383 | 0.013285 | 0.012453 | 0.012381 | 0.005525 | 0.007851 | -0.003023 | 0.016151 | -0.010902 | 0.015009 | 21.226 | No |
| rs17165948 | 7 | 93601541 | A/G | -0.039786 | 0.008686 | 0.014818 | 0.017750 | 0.062495 | 0.016322 | 0.003370 | 0.010600 | 0.001887 | 0.021510 | -0.010597 | 0.019716 | 20.981 | No |
| rs6943111 | 7 | 113621296 | T/C | 0.021327 | 0.004379 | -0.026678 | 0.008877 | -0.011893 | 0.008100 | -0.004021 | 0.005310 | -0.022298 | 0.010699 | 0.028469 | 0.009724 | 23.720 | No |
| rs112484790 | 9 | 9150522 | T/C | -0.069284 | 0.013921 | 0.073670 | 0.029669 | 0.066054 | 0.027477 | -0.011019 | 0.016904 | -0.010713 | 0.035181 | 0.032062 | 0.032837 | 24.770 | No |
| rs4791741 | 17 | 8612028 | A/G | -0.023562 | 0.004962 | 0.024768 | 0.010203 | 0.014357 | 0.009336 | -0.002949 | 0.006028 | -0.004839 | 0.012224 | 0.014478 | 0.011166 | 22.548 | No |
| rs140321351 | 17 | 26977569 | T/C | -0.051885 | 0.011055 | 0.030712 | 0.022369 | 0.067965 | 0.021214 | 0.002512 | 0.013440 | 0.012154 | 0.027016 | -0.005360 | 0.025256 | 22.028 | No |

**Table S391:** Hay fever $\rightarrow$ Ever used cannabis (11 SNPs, 0 at the stricter selection threshold)

| | | | | Exposure | | | | | | Outcome | | | | | | | |
|---|---|---|---|---|---|---|---|---|---|---|---|---|---|---|---|---|---|
| SNP | Chr | Position (bp) | EA/OA | $\hat{\gamma}_o$ | SE | $\hat{\gamma}_f$ | SE | $\hat{\gamma}_m$ | SE | $\hat{\beta}_o$ | SE | $\hat{\beta}_f$ | SE | $\hat{\beta}_m$ | SE | $F$ | Strict |
| rs58650454 | 1 | 241112599 | G/T | -0.050408 | 0.010681 | 0.069758 | 0.021260 | 0.034110 | 0.019605 | -0.004423 | 0.017942 | 0.068590 | 0.035759 | -0.074040 | 0.032870 | 22.273 | No |
| rs55820630 | 3 | 171679715 | T/G | -0.022608 | 0.004939 | 0.022246 | 0.010145 | 0.016729 | 0.009378 | -0.011668 | 0.008351 | 0.010544 | 0.016863 | 0.019063 | 0.015456 | 20.953 | No |
| rs13181346 | 5 | 65828056 | C/T | -0.023223 | 0.004730 | 0.005139 | 0.009635 | 0.034495 | 0.008816 | 0.005321 | 0.008014 | 0.000519 | 0.016077 | -0.010302 | 0.014698 | 24.105 | No |
| rs2021408 | 6 | 33046726 | C/T | -0.026939 | 0.005477 | 0.027612 | 0.011216 | 0.003442 | 0.010423 | -0.010600 | 0.009210 | 0.003232 | 0.018396 | 0.015700 | 0.017096 | 24.192 | No |
| rs12213593 | 6 | 152896250 | A/T | -0.024493 | 0.005030 | 0.029705 | 0.010253 | 0.019897 | 0.009450 | 0.009561 | 0.008489 | -0.024580 | 0.017628 | 0.005699 | 0.016094 | 23.711 | No |
| rs9791485 | 7 | 40253029 | G/A | -0.029601 | 0.006425 | 0.045383 | 0.013285 | 0.012453 | 0.012381 | 0.004465 | 0.010926 | 0.004255 | 0.022235 | -0.008886 | 0.020380 | 21.226 | No |
| rs17165948 | 7 | 93601541 | A/G | -0.039786 | 0.008686 | 0.014818 | 0.017750 | 0.062495 | 0.016322 | 0.004309 | 0.015062 | -0.021378 | 0.029194 | 0.015104 | 0.026885 | 20.981 | No |
| rs6943111 | 7 | 113621296 | T/C | 0.021327 | 0.004379 | -0.026678 | 0.008877 | -0.011893 | 0.008100 | 0.002038 | 0.007428 | -0.028830 | 0.014738 | 0.014363 | 0.013613 | 23.720 | No |
| rs112484790 | 9 | 9150522 | T/C | -0.069284 | 0.013921 | 0.073670 | 0.029669 | 0.066054 | 0.027477 | -0.011681 | 0.024116 | -0.014482 | 0.050736 | 0.034760 | 0.047932 | 24.770 | No |
| rs4791741 | 17 | 8612028 | A/G | -0.023562 | 0.004962 | 0.024768 | 0.010203 | 0.014357 | 0.009336 | 0.015271 | 0.008397 | -0.032377 | 0.017267 | 0.002755 | 0.015967 | 22.548 | No |
| rs140321351 | 17 | 26977569 | T/C | -0.051885 | 0.011055 | 0.030712 | 0.022369 | 0.067965 | 0.021214 | 0.038167 | 0.018566 | 0.000108 | 0.036994 | -0.065008 | 0.035405 | 22.028 | No |

**Table S392:** Hay fever $\rightarrow$ $\text{FEV}_1$ (11 SNPs, 0 at the stricter selection threshold)

| | | | | Exposure | | | | | | Outcome | | | | | | | |
|---|---|---|---|---|---|---|---|---|---|---|---|---|---|---|---|---|---|
| SNP | Chr | Position (bp) | EA/OA | $\hat{\gamma}_o$ | SE | $\hat{\gamma}_f$ | SE | $\hat{\gamma}_m$ | SE | $\hat{\beta}_o$ | SE | $\hat{\beta}_f$ | SE | $\hat{\beta}_m$ | SE | $F$ | Strict |
| rs58650454 | 1 | 241112599 | G/T | -0.050408 | 0.010681 | 0.069758 | 0.021260 | 0.034110 | 0.019605 | -0.002744 | 0.024608 | 0.076417 | 0.047728 | -0.083939 | 0.044132 | 22.273 | No |
| rs55820630 | 3 | 171679715 | T/G | -0.022608 | 0.004939 | 0.022246 | 0.010145 | 0.016729 | 0.009378 | -0.003554 | 0.011359 | -0.045459 | 0.022892 | 0.047231 | 0.021021 | 20.953 | No |
| rs13181346 | 5 | 65828056 | C/T | -0.023223 | 0.004730 | 0.005139 | 0.009635 | 0.034495 | 0.008816 | 0.013015 | 0.010873 | -0.024344 | 0.021805 | -0.001045 | 0.019898 | 24.105 | No |
| rs2021408 | 6 | 33046726 | C/T | -0.026939 | 0.005477 | 0.027612 | 0.011216 | 0.003442 | 0.010423 | 0.025562 | 0.012615 | -0.036227 | 0.025227 | 0.010760 | 0.023257 | 24.192 | No |
| rs12213593 | 6 | 152896250 | A/T | -0.024493 | 0.005030 | 0.029705 | 0.010253 | 0.019897 | 0.009450 | 0.002836 | 0.011586 | 0.006641 | 0.023155 | -0.019700 | 0.021266 | 23.711 | No |
| rs9791485 | 7 | 40253029 | G/A | -0.029601 | 0.006425 | 0.045383 | 0.013285 | 0.012453 | 0.012381 | 0.023125 | 0.014839 | -0.023955 | 0.030304 | -0.023835 | 0.028049 | 21.226 | No |
| rs17165948 | 7 | 93601541 | A/G | -0.039786 | 0.008686 | 0.014818 | 0.017750 | 0.062495 | 0.016322 | 0.026503 | 0.019986 | 0.010656 | 0.040066 | -0.050583 | 0.036596 | 20.981 | No |
| rs6943111 | 7 | 113621296 | T/C | 0.021327 | 0.004379 | -0.026678 | 0.008877 | -0.011893 | 0.008100 | -0.016531 | 0.010043 | 0.015326 | 0.020047 | 0.001503 | 0.018190 | 23.720 | No |
| rs112484790 | 9 | 9150522 | T/C | -0.069284 | 0.013921 | 0.073670 | 0.029669 | 0.066054 | 0.027477 | 0.024825 | 0.031993 | -0.048490 | 0.065464 | -0.022769 | 0.060924 | 24.770 | No |
| rs4791741 | 17 | 8612028 | A/G | -0.023562 | 0.004962 | 0.024768 | 0.010203 | 0.014357 | 0.009336 | -0.012587 | 0.011402 | 0.004850 | 0.022964 | 0.019338 | 0.020937 | 22.548 | No |
| rs140321351 | 17 | 26977569 | T/C | -0.051885 | 0.011055 | 0.030712 | 0.022369 | 0.067965 | 0.021214 | 0.026754 | 0.025456 | 0.008767 | 0.050596 | -0.047957 | 0.047114 | 22.028 | No |

**Table S393:** Hay fever → HDL cholesterol (11 SNPs, 0 at the stricter selection threshold)

| | | | | Exposure | | | | | | Outcome | | | | | | | |
|---|---|---|---|---|---|---|---|---|---|---|---|---|---|---|---|---|---|
| SNP | Chr | Position (bp) | EA/OA | $\hat{\gamma}_o$ | SE | $\hat{\gamma}_f$ | SE | $\hat{\gamma}_m$ | SE | $\hat{\beta}_o$ | SE | $\hat{\beta}_f$ | SE | $\hat{\beta}_m$ | SE | $F$ | Strict |
| rs58650454 | 1 | 241112599 | G/T | -0.050408 | 0.010681 | 0.069758 | 0.021260 | 0.034110 | 0.019605 | 0.046308 | 0.027770 | -0.023750 | 0.054467 | -0.073827 | 0.050334 | 22.273 | No |
| rs55820630 | 3 | 171679715 | T/G | -0.022608 | 0.004939 | 0.022246 | 0.010145 | 0.016729 | 0.009378 | 0.006050 | 0.012856 | -0.012219 | 0.026009 | -0.013980 | 0.023960 | 20.953 | No |
| rs13181346 | 5 | 65828056 | C/T | -0.023223 | 0.004730 | 0.005139 | 0.009635 | 0.034495 | 0.008816 | 0.001771 | 0.012223 | -0.020622 | 0.024766 | 0.009357 | 0.022708 | 24.105 | No |
| rs2021408 | 6 | 33046726 | C/T | -0.026939 | 0.005477 | 0.027612 | 0.011216 | 0.003442 | 0.010423 | 0.000002 | 0.014248 | -0.027895 | 0.028626 | 0.023447 | 0.026417 | 24.192 | No |
| rs12213593 | 6 | 152896250 | A/T | -0.024493 | 0.005030 | 0.029705 | 0.010253 | 0.019897 | 0.009450 | 0.006125 | 0.013028 | 0.018698 | 0.026263 | -0.043561 | 0.024128 | 23.711 | No |
| rs9791485 | 7 | 40253029 | G/A | -0.029601 | 0.006425 | 0.045383 | 0.013285 | 0.012453 | 0.012381 | -0.008476 | 0.016746 | -0.008300 | 0.034519 | 0.027036 | 0.032211 | 21.226 | No |
| rs17165948 | 7 | 93601541 | A/G | -0.039786 | 0.008686 | 0.014818 | 0.017750 | 0.062495 | 0.016322 | 0.022848 | 0.022798 | -0.006790 | 0.045787 | -0.025614 | 0.042137 | 20.981 | No |
| rs6943111 | 7 | 113621296 | T/C | 0.021327 | 0.004379 | -0.026678 | 0.008877 | -0.011893 | 0.008100 | -0.023700 | 0.011343 | 0.009478 | 0.022800 | 0.027943 | 0.020706 | 23.720 | No |
| rs112484790 | 9 | 9150522 | T/C | -0.069284 | 0.013921 | 0.073670 | 0.029669 | 0.066054 | 0.027477 | -0.000859 | 0.036152 | -0.013979 | 0.073997 | 0.015561 | 0.068663 | 24.770 | No |
| rs4791741 | 17 | 8612028 | A/G | -0.023562 | 0.004962 | 0.024768 | 0.010203 | 0.014357 | 0.009336 | 0.007054 | 0.012799 | -0.035693 | 0.026042 | 0.023197 | 0.023929 | 22.548 | No |
| rs140321351 | 17 | 26977569 | T/C | -0.051885 | 0.011055 | 0.030712 | 0.022369 | 0.067965 | 0.021214 | -0.000332 | 0.028577 | -0.045460 | 0.057007 | 0.065218 | 0.053315 | 22.028 | No |

**Table S394:** Hay fever → Height (11 SNPs, 0 at the stricter selection threshold)

| | | | | Exposure | | | | | | Outcome | | | | | | | |
|---|---|---|---|---|---|---|---|---|---|---|---|---|---|---|---|---|---|
| SNP | Chr | Position (bp) | EA/OA | $\hat{\gamma}_o$ | SE | $\hat{\gamma}_f$ | SE | $\hat{\gamma}_m$ | SE | $\hat{\beta}_o$ | SE | $\hat{\beta}_f$ | SE | $\hat{\beta}_m$ | SE | $F$ | Strict |
| rs58650454 | 1 | 241112599 | G/T | -0.050408 | 0.010681 | 0.069758 | 0.021260 | 0.034110 | 0.019605 | -0.006777 | 0.021920 | 0.035433 | 0.041919 | -0.025421 | 0.038985 | 22.273 | No |
| rs55820630 | 3 | 171679715 | T/G | -0.022608 | 0.004939 | 0.022246 | 0.010145 | 0.016729 | 0.009378 | -0.001846 | 0.010053 | 0.017733 | 0.020052 | -0.021194 | 0.018616 | 20.953 | No |
| rs13181346 | 5 | 65828056 | C/T | -0.023223 | 0.004730 | 0.005139 | 0.009635 | 0.034495 | 0.008816 | 0.004997 | 0.009582 | -0.000972 | 0.019034 | -0.004630 | 0.017482 | 24.105 | No |
| rs2021408 | 6 | 33046726 | C/T | -0.026939 | 0.005477 | 0.027612 | 0.011216 | 0.003442 | 0.010423 | -0.029351 | 0.011207 | 0.022691 | 0.022167 | -0.007753 | 0.020572 | 24.192 | No |
| rs12213593 | 6 | 152896250 | A/T | -0.024493 | 0.005030 | 0.029705 | 0.010253 | 0.019897 | 0.009450 | -0.006427 | 0.010222 | -0.000268 | 0.020338 | 0.002835 | 0.018827 | 23.711 | No |
| rs9791485 | 7 | 40253029 | G/A | -0.029601 | 0.006425 | 0.045383 | 0.013285 | 0.012453 | 0.012381 | -0.011039 | 0.013310 | 0.034496 | 0.026638 | -0.011952 | 0.024830 | 21.226 | No |
| rs17165948 | 7 | 93601541 | A/G | -0.039786 | 0.008686 | 0.014818 | 0.017750 | 0.062495 | 0.016322 | 0.016220 | 0.017930 | -0.010101 | 0.035293 | -0.029906 | 0.032508 | 20.981 | No |
| rs6943111 | 7 | 113621296 | T/C | 0.021327 | 0.004379 | -0.026678 | 0.008877 | -0.011893 | 0.008100 | -0.005190 | 0.008847 | 0.003500 | 0.017545 | 0.000319 | 0.016039 | 23.720 | No |
| rs112484790 | 9 | 9150522 | T/C | -0.069284 | 0.013921 | 0.073670 | 0.029669 | 0.066054 | 0.027477 | 0.000542 | 0.028615 | -0.067660 | 0.057759 | 0.062954 | 0.054103 | 24.770 | No |
| rs4791741 | 17 | 8612028 | A/G | -0.023562 | 0.004962 | 0.024768 | 0.010203 | 0.014357 | 0.009336 | -0.003541 | 0.010044 | 0.002184 | 0.020112 | 0.006103 | 0.018466 | 22.548 | No |
| rs140321351 | 17 | 26977569 | T/C | -0.051885 | 0.011055 | 0.030712 | 0.022369 | 0.067965 | 0.021214 | -0.029526 | 0.022718 | 0.012940 | 0.044333 | -0.000078 | 0.041704 | 22.028 | No |

**Table S395:** Hay fever → Hourly income (11 SNPs, 0 at the stricter selection threshold)

| | | | | Exposure | | | | | | Outcome | | | | | | | |
|---|---|---|---|---|---|---|---|---|---|---|---|---|---|---|---|---|---|
| SNP | Chr | Position (bp) | EA/OA | $\hat{\gamma}_o$ | SE | $\hat{\gamma}_f$ | SE | $\hat{\gamma}_m$ | SE | $\hat{\beta}_o$ | SE | $\hat{\beta}_f$ | SE | $\hat{\beta}_m$ | SE | $F$ | Strict |
| rs58650454 | 1 | 241112599 | G/T | -0.050408 | 0.010681 | 0.069758 | 0.021260 | 0.034110 | 0.019605 | -0.039551 | 0.031984 | 0.023212 | 0.057568 | 0.029390 | 0.052218 | 22.273 | No |
| rs55820630 | 3 | 171679715 | T/G | -0.022608 | 0.004939 | 0.022246 | 0.010145 | 0.016729 | 0.009378 | -0.015476 | 0.014740 | 0.036980 | 0.027471 | -0.006262 | 0.024901 | 20.953 | No |
| rs13181346 | 5 | 65828056 | C/T | -0.023223 | 0.004730 | 0.005139 | 0.009635 | 0.034495 | 0.008816 | 0.005373 | 0.014051 | 0.007425 | 0.026120 | -0.010290 | 0.023338 | 24.105 | No |
| rs2021408 | 6 | 33046726 | C/T | -0.026939 | 0.005477 | 0.027612 | 0.011216 | 0.003442 | 0.010423 | -0.004504 | 0.016351 | -0.016739 | 0.030250 | 0.007891 | 0.027467 | 24.192 | No |
| rs12213593 | 6 | 152896250 | A/T | -0.024493 | 0.005030 | 0.029705 | 0.010253 | 0.019897 | 0.009450 | -0.023254 | 0.015073 | 0.015061 | 0.027782 | 0.025636 | 0.025113 | 23.711 | No |
| rs9791485 | 7 | 40253029 | G/A | -0.029601 | 0.006425 | 0.045383 | 0.013285 | 0.012453 | 0.012381 | -0.030201 | 0.019157 | 0.010536 | 0.036060 | 0.035190 | 0.033170 | 21.226 | No |
| rs17165948 | 7 | 93601541 | A/G | -0.039786 | 0.008686 | 0.014818 | 0.017750 | 0.062495 | 0.016322 | -0.019392 | 0.025939 | 0.011875 | 0.048327 | 0.047682 | 0.043286 | 20.981 | No |
| rs6943111 | 7 | 113621296 | T/C | 0.021327 | 0.004379 | -0.026678 | 0.008877 | -0.011893 | 0.008100 | 0.002740 | 0.013007 | -0.012357 | 0.024024 | -0.008352 | 0.021373 | 23.720 | No |
| rs112484790 | 9 | 9150522 | T/C | -0.069284 | 0.013921 | 0.073670 | 0.029669 | 0.066054 | 0.027477 | -0.027743 | 0.042073 | -0.082095 | 0.079291 | 0.143314 | 0.072526 | 24.770 | No |
| rs4791741 | 17 | 8612028 | A/G | -0.023562 | 0.004962 | 0.024768 | 0.010203 | 0.014357 | 0.009336 | 0.003629 | 0.014876 | 0.035096 | 0.027411 | -0.043814 | 0.024603 | 22.548 | No |
| rs140321351 | 17 | 26977569 | T/C | -0.051885 | 0.011055 | 0.030712 | 0.022369 | 0.067965 | 0.021214 | -0.020977 | 0.032479 | -0.049000 | 0.059881 | 0.054867 | 0.055795 | 22.028 | No |

**Table S396:** Hay fever → Household income (11 SNPs, 0 at the stricter selection threshold)

| | | | | Exposure | | | | | | Outcome | | | | | | | |
|---|---|---|---|---|---|---|---|---|---|---|---|---|---|---|---|---|---|
| SNP | Chr | Position (bp) | EA/OA | $\hat{\gamma}_o$ | SE | $\hat{\gamma}_f$ | SE | $\hat{\gamma}_m$ | SE | $\hat{\beta}_o$ | SE | $\hat{\beta}_f$ | SE | $\hat{\beta}_m$ | SE | $F$ | Strict |
| rs58650454 | 1 | 241112599 | G/T | -0.050408 | 0.010681 | 0.069758 | 0.021260 | 0.034110 | 0.019605 | -0.006445 | 0.026058 | 0.046922 | 0.049505 | -0.041744 | 0.045581 | 22.273 | No |
| rs55820630 | 3 | 171679715 | T/G | -0.022608 | 0.004939 | 0.022246 | 0.010145 | 0.016729 | 0.009378 | 0.011147 | 0.011988 | -0.010223 | 0.023782 | -0.013092 | 0.021820 | 20.953 | No |
| rs13181346 | 5 | 65828056 | C/T | -0.023223 | 0.004730 | 0.005139 | 0.009635 | 0.034495 | 0.008816 | 0.010491 | 0.011427 | -0.021497 | 0.022618 | 0.007320 | 0.020526 | 24.105 | No |
| rs2021408 | 6 | 33046726 | C/T | -0.026939 | 0.005477 | 0.027612 | 0.011216 | 0.003442 | 0.010423 | -0.011042 | 0.013274 | 0.045822 | 0.026301 | -0.036185 | 0.024248 | 24.192 | No |
| rs12213593 | 6 | 152896250 | A/T | -0.024493 | 0.005030 | 0.029705 | 0.010253 | 0.019897 | 0.009450 | -0.010483 | 0.012191 | 0.035253 | 0.024070 | -0.013341 | 0.022019 | 23.711 | No |
| rs9791485 | 7 | 40253029 | G/A | -0.029601 | 0.006425 | 0.045383 | 0.013285 | 0.012453 | 0.012381 | -0.001346 | 0.015666 | -0.016857 | 0.031563 | 0.017184 | 0.029323 | 21.226 | No |
| rs17165948 | 7 | 93601541 | A/G | -0.039786 | 0.008686 | 0.014818 | 0.017750 | 0.062495 | 0.016322 | -0.005088 | 0.021124 | -0.003525 | 0.041822 | 0.033918 | 0.038250 | 20.981 | No |
| rs6943111 | 7 | 113621296 | T/C | 0.021327 | 0.004379 | -0.026678 | 0.008877 | -0.011893 | 0.008100 | -0.005394 | 0.010572 | 0.019849 | 0.020781 | -0.015495 | 0.018818 | 23.720 | No |
| rs112484790 | 9 | 9150522 | T/C | -0.069284 | 0.013921 | 0.073670 | 0.029669 | 0.066054 | 0.027477 | -0.025930 | 0.033734 | -0.055570 | 0.068150 | 0.123621 | 0.063188 | 24.770 | No |
| rs4791741 | 17 | 8612028 | A/G | -0.023562 | 0.004962 | 0.024768 | 0.010203 | 0.014357 | 0.009336 | -0.017762 | 0.012014 | 0.014892 | 0.023804 | 0.009558 | 0.021678 | 22.548 | No |
| rs140321351 | 17 | 26977569 | T/C | -0.051885 | 0.011055 | 0.030712 | 0.022369 | 0.067965 | 0.021214 | -0.066486 | 0.026727 | 0.116527 | 0.052874 | -0.026902 | 0.049367 | 22.028 | No |

**Table S397:** Hay fever → Migraine (11 SNPs, 0 at the stricter selection threshold)

| | | | | Exposure | | | | | | Outcome | | | | | | | |
|---|---|---|---|---|---|---|---|---|---|---|---|---|---|---|---|---|---|
| SNP | Chr | Position (bp) | EA/OA | $\hat{\gamma}_o$ | SE | $\hat{\gamma}_f$ | SE | $\hat{\gamma}_m$ | SE | $\hat{\beta}_o$ | SE | $\hat{\beta}_f$ | SE | $\hat{\beta}_m$ | SE | $F$ | Strict |
| rs58650454 | 1 | 241112599 | G/T | -0.050408 | 0.010681 | 0.069758 | 0.021260 | 0.034110 | 0.019605 | -0.007155 | 0.008451 | -0.002513 | 0.016517 | 0.016846 | 0.015262 | 22.273 | No |
| rs55820630 | 3 | 171679715 | T/G | -0.022608 | 0.004939 | 0.022246 | 0.010145 | 0.016729 | 0.009378 | 0.000834 | 0.003940 | 0.005713 | 0.007891 | -0.008149 | 0.007244 | 20.953 | No |
| rs13181346 | 5 | 65828056 | C/T | -0.023223 | 0.004730 | 0.005139 | 0.009635 | 0.034495 | 0.008816 | 0.001199 | 0.003754 | 0.004712 | 0.007520 | -0.005561 | 0.006854 | 24.105 | No |
| rs2021408 | 6 | 33046726 | C/T | -0.026939 | 0.005477 | 0.027612 | 0.011216 | 0.003442 | 0.010423 | -0.005826 | 0.004350 | 0.004063 | 0.008739 | 0.007891 | 0.008071 | 24.192 | No |
| rs12213593 | 6 | 152896250 | A/T | -0.024493 | 0.005030 | 0.029705 | 0.010253 | 0.019897 | 0.009450 | -0.000312 | 0.003988 | 0.012098 | 0.007970 | -0.007841 | 0.007330 | 23.711 | No |
| rs9791485 | 7 | 40253029 | G/A | -0.029601 | 0.006425 | 0.045383 | 0.013285 | 0.012453 | 0.012381 | -0.000370 | 0.005111 | -0.008925 | 0.010414 | 0.006493 | 0.009637 | 21.226 | No |
| rs17165948 | 7 | 93601541 | A/G | -0.039786 | 0.008686 | 0.014818 | 0.017750 | 0.062495 | 0.016322 | 0.003784 | 0.006898 | -0.004555 | 0.013834 | -0.004794 | 0.012658 | 20.981 | No |
| rs6943111 | 7 | 113621296 | T/C | 0.021327 | 0.004379 | -0.026678 | 0.008877 | -0.011893 | 0.008100 | 0.002799 | 0.003470 | 0.000593 | 0.006900 | -0.007404 | 0.006267 | 23.720 | No |
| rs112484790 | 9 | 9150522 | T/C | -0.069284 | 0.013921 | 0.073670 | 0.029669 | 0.066054 | 0.027477 | -0.010760 | 0.011025 | 0.025174 | 0.022659 | -0.007076 | 0.021102 | 24.770 | No |
| rs4791741 | 17 | 8612028 | A/G | -0.023562 | 0.004962 | 0.024768 | 0.010203 | 0.014357 | 0.009336 | -0.001863 | 0.003937 | 0.005268 | 0.007896 | -0.002808 | 0.007222 | 22.548 | No |
| rs140321351 | 17 | 26977569 | T/C | -0.051885 | 0.011055 | 0.030712 | 0.022369 | 0.067965 | 0.021214 | -0.004629 | 0.008764 | -0.009184 | 0.017339 | 0.011962 | 0.016255 | 22.028 | No |

**Table S398:** Hay fever → Morningness (11 SNPs, 0 at the stricter selection threshold)

| | | | | Exposure | | | | | | Outcome | | | | | | | |
|---|---|---|---|---|---|---|---|---|---|---|---|---|---|---|---|---|---|
| SNP | Chr | Position (bp) | EA/OA | $\hat{\gamma}_o$ | SE | $\hat{\gamma}_f$ | SE | $\hat{\gamma}_m$ | SE | $\hat{\beta}_o$ | SE | $\hat{\beta}_f$ | SE | $\hat{\beta}_m$ | SE | $F$ | Strict |
| rs58650454 | 1 | 241112599 | G/T | -0.050408 | 0.010681 | 0.069758 | 0.021260 | 0.034110 | 0.019605 | 0.034371 | 0.026705 | 0.007283 | 0.051769 | -0.062218 | 0.047701 | 22.273 | No |
| rs55820630 | 3 | 171679715 | T/G | -0.022608 | 0.004939 | 0.022246 | 0.010145 | 0.016729 | 0.009378 | -0.000033 | 0.012350 | -0.021076 | 0.024846 | 0.019450 | 0.022834 | 20.953 | No |
| rs13181346 | 5 | 65828056 | C/T | -0.023223 | 0.004730 | 0.005139 | 0.009635 | 0.034495 | 0.008816 | 0.022676 | 0.011787 | -0.067633 | 0.023622 | 0.018165 | 0.021496 | 24.105 | No |
| rs2021408 | 6 | 33046726 | C/T | -0.026939 | 0.005477 | 0.027612 | 0.011216 | 0.003442 | 0.010423 | 0.030170 | 0.013691 | -0.011423 | 0.027398 | -0.029070 | 0.025271 | 24.192 | No |
| rs12213593 | 6 | 152896250 | A/T | -0.024493 | 0.005030 | 0.029705 | 0.010253 | 0.019897 | 0.009450 | 0.019863 | 0.012545 | -0.022242 | 0.025141 | -0.016201 | 0.023078 | 23.711 | No |
| rs9791485 | 7 | 40253029 | G/A | -0.029601 | 0.006425 | 0.045383 | 0.013285 | 0.012453 | 0.012381 | 0.000016 | 0.016063 | 0.021391 | 0.032760 | -0.018138 | 0.030414 | 21.226 | No |
| rs17165948 | 7 | 93601541 | A/G | -0.039786 | 0.008686 | 0.014818 | 0.017750 | 0.062495 | 0.016322 | -0.024035 | 0.021681 | 0.085196 | 0.043655 | -0.036693 | 0.039920 | 20.981 | No |
| rs6943111 | 7 | 113621296 | T/C | 0.021327 | 0.004379 | -0.026678 | 0.008877 | -0.011893 | 0.008100 | -0.017485 | 0.010903 | 0.033735 | 0.021726 | 0.000561 | 0.019716 | 23.720 | No |
| rs112484790 | 9 | 9150522 | T/C | -0.069284 | 0.013921 | 0.073670 | 0.029669 | 0.066054 | 0.027477 | 0.037770 | 0.034583 | -0.042277 | 0.071458 | -0.034487 | 0.066629 | 24.770 | No |
| rs4791741 | 17 | 8612028 | A/G | -0.023562 | 0.004962 | 0.024768 | 0.010203 | 0.014357 | 0.009336 | -0.026930 | 0.012361 | 0.009804 | 0.024817 | 0.041256 | 0.022642 | 22.548 | No |
| rs140321351 | 17 | 26977569 | T/C | -0.051885 | 0.011055 | 0.030712 | 0.022369 | 0.067965 | 0.021214 | -0.020394 | 0.027485 | 0.002389 | 0.054809 | 0.040703 | 0.051224 | 22.028 | No |

**Table S399:** Hay fever → Myopia (11 SNPs, 0 at the stricter selection threshold)

| | | | | Exposure | | | | | | Outcome | | | | | | | |
|---|---|---|---|---|---|---|---|---|---|---|---|---|---|---|---|---|---|
| SNP | Chr | Position (bp) | EA/OA | $\hat{\gamma}_o$ | SE | $\hat{\gamma}_f$ | SE | $\hat{\gamma}_m$ | SE | $\hat{\beta}_o$ | SE | $\hat{\beta}_f$ | SE | $\hat{\beta}_m$ | SE | $F$ | Strict |
| rs58650454 | 1 | 241112599 | G/T | -0.050408 | 0.010681 | 0.069758 | 0.021260 | 0.034110 | 0.019605 | -0.001663 | 0.020184 | 0.026020 | 0.034404 | -0.031746 | 0.030872 | 22.273 | No |
| rs55820630 | 3 | 171679715 | T/G | -0.022608 | 0.004939 | 0.022246 | 0.010145 | 0.016729 | 0.009378 | -0.009509 | 0.009114 | 0.019829 | 0.016123 | -0.000989 | 0.014496 | 20.953 | No |
| rs13181346 | 5 | 65828056 | C/T | -0.023223 | 0.004730 | 0.005139 | 0.009635 | 0.034495 | 0.008816 | 0.005998 | 0.008690 | 0.001451 | 0.015399 | -0.005471 | 0.013765 | 24.105 | No |
| rs2021408 | 6 | 33046726 | C/T | -0.026939 | 0.005477 | 0.027612 | 0.011216 | 0.003442 | 0.010423 | 0.003481 | 0.010202 | -0.009841 | 0.018020 | -0.000419 | 0.016638 | 24.192 | No |
| rs12213593 | 6 | 152896250 | A/T | -0.024493 | 0.005030 | 0.029705 | 0.010253 | 0.019897 | 0.009450 | 0.019849 | 0.009283 | -0.029536 | 0.016450 | -0.006532 | 0.014804 | 23.711 | No |
| rs9791485 | 7 | 40253029 | G/A | -0.029601 | 0.006425 | 0.045383 | 0.013285 | 0.012453 | 0.012381 | -0.008299 | 0.011846 | 0.005006 | 0.021175 | 0.013301 | 0.019367 | 21.226 | No |
| rs17165948 | 7 | 93601541 | A/G | -0.039786 | 0.008686 | 0.014818 | 0.017750 | 0.062495 | 0.016322 | -0.030832 | 0.016333 | 0.022635 | 0.028526 | 0.037280 | 0.025693 | 20.981 | No |
| rs6943111 | 7 | 113621296 | T/C | 0.021327 | 0.004379 | -0.026678 | 0.008877 | -0.011893 | 0.008100 | 0.003357 | 0.008131 | 0.005373 | 0.014231 | -0.011346 | 0.012585 | 23.720 | No |
| rs112484790 | 9 | 9150522 | T/C | -0.069284 | 0.013921 | 0.073670 | 0.029669 | 0.066054 | 0.027477 | 0.006526 | 0.025879 | 0.046057 | 0.047242 | -0.054010 | 0.042841 | 24.770 | No |
| rs4791741 | 17 | 8612028 | A/G | -0.023562 | 0.004962 | 0.024768 | 0.010203 | 0.014357 | 0.009336 | 0.007337 | 0.009145 | -0.005510 | 0.016288 | -0.008395 | 0.014596 | 22.548 | No |
| rs140321351 | 17 | 26977569 | T/C | -0.051885 | 0.011055 | 0.030712 | 0.022369 | 0.067965 | 0.021214 | -0.037512 | 0.020332 | 0.101751 | 0.035154 | -0.036520 | 0.032309 | 22.028 | No |

**Table S400:** Hay fever → Neuroticism (11 SNPs, 0 at the stricter selection threshold)

| | | | | Exposure | | | | | | Outcome | | | | | | | |
|---|---|---|---|---|---|---|---|---|---|---|---|---|---|---|---|---|---|
| SNP | Chr | Position (bp) | EA/OA | $\hat{\gamma}_o$ | SE | $\hat{\gamma}_f$ | SE | $\hat{\gamma}_m$ | SE | $\hat{\beta}_o$ | SE | $\hat{\beta}_f$ | SE | $\hat{\beta}_m$ | SE | $F$ | Strict |
| rs58650454 | 1 | 241112599 | G/T | -0.050408 | 0.010681 | 0.069758 | 0.021260 | 0.034110 | 0.019605 | 0.001602 | 0.029322 | 0.047036 | 0.056583 | -0.057408 | 0.051956 | 22.273 | No |
| rs55820630 | 3 | 171679715 | T/G | -0.022608 | 0.004939 | 0.022246 | 0.010145 | 0.016729 | 0.009378 | 0.008341 | 0.013608 | -0.033335 | 0.027066 | 0.016430 | 0.024763 | 20.953 | No |
| rs13181346 | 5 | 65828056 | C/T | -0.023223 | 0.004730 | 0.005139 | 0.009635 | 0.034495 | 0.008816 | -0.000349 | 0.012989 | -0.009420 | 0.025680 | 0.008540 | 0.023353 | 24.105 | No |
| rs2021408 | 6 | 33046726 | C/T | -0.026939 | 0.005477 | 0.027612 | 0.011216 | 0.003442 | 0.010423 | -0.011036 | 0.015057 | -0.002554 | 0.029700 | 0.038121 | 0.027376 | 24.192 | No |
| rs12213593 | 6 | 152896250 | A/T | -0.024493 | 0.005030 | 0.029705 | 0.010253 | 0.019897 | 0.009450 | -0.017881 | 0.013920 | -0.015313 | 0.027527 | 0.043331 | 0.025153 | 23.711 | No |
| rs9791485 | 7 | 40253029 | G/A | -0.029601 | 0.006425 | 0.045383 | 0.013285 | 0.012453 | 0.012381 | -0.007102 | 0.017756 | -0.024463 | 0.035914 | 0.043601 | 0.033254 | 21.226 | No |
| rs17165948 | 7 | 93601541 | A/G | -0.039786 | 0.008686 | 0.014818 | 0.017750 | 0.062495 | 0.016322 | -0.043695 | 0.023878 | 0.081671 | 0.047273 | 0.008262 | 0.043498 | 20.981 | No |
| rs6943111 | 7 | 113621296 | T/C | 0.021327 | 0.004379 | -0.026678 | 0.008877 | -0.011893 | 0.008100 | -0.005649 | 0.012023 | 0.001291 | 0.023626 | 0.003475 | 0.021340 | 23.720 | No |
| rs112484790 | 9 | 9150522 | T/C | -0.069284 | 0.013921 | 0.073670 | 0.029669 | 0.066054 | 0.027477 | -0.085142 | 0.037869 | 0.021446 | 0.077407 | 0.119178 | 0.071849 | 24.770 | No |
| rs4791741 | 17 | 8612028 | A/G | -0.023562 | 0.004962 | 0.024768 | 0.010203 | 0.014357 | 0.009336 | 0.014652 | 0.013580 | -0.006822 | 0.026973 | -0.029812 | 0.024667 | 22.548 | No |
| rs140321351 | 17 | 26977569 | T/C | -0.051885 | 0.011055 | 0.030712 | 0.022369 | 0.067965 | 0.021214 | -0.007622 | 0.030294 | 0.066499 | 0.059649 | -0.041927 | 0.055838 | 22.028 | No |

**Table S401:** Hay fever $\rightarrow$ Non-HDL cholesterol (11 SNPs, 0 at the stricter selection threshold)

| | | | | Exposure | | | | | | Outcome | | | | | | | |
|---|---|---|---|---|---|---|---|---|---|---|---|---|---|---|---|---|---|
| SNP | Chr | Position (bp) | EA/OA | $\hat{\gamma}_o$ | SE | $\hat{\gamma}_f$ | SE | $\hat{\gamma}_m$ | SE | $\hat{\beta}_o$ | SE | $\hat{\beta}_f$ | SE | $\hat{\beta}_m$ | SE | $F$ | Strict |
| rs58650454 | 1 | 241112599 | G/T | -0.050408 | 0.010681 | 0.069758 | 0.021260 | 0.034110 | 0.019605 | 0.022590 | 0.026879 | -0.110660 | 0.052997 | 0.068380 | 0.048931 | 22.273 | No |
| rs55820630 | 3 | 171679715 | T/G | -0.022608 | 0.004939 | 0.022246 | 0.010145 | 0.016729 | 0.009378 | -0.027017 | 0.012447 | 0.067367 | 0.025275 | -0.014915 | 0.023239 | 20.953 | No |
| rs13181346 | 5 | 65828056 | C/T | -0.023223 | 0.004730 | 0.005139 | 0.009635 | 0.034495 | 0.008816 | 0.011380 | 0.011856 | -0.031522 | 0.024028 | 0.010089 | 0.021936 | 24.105 | No |
| rs2021408 | 6 | 33046726 | C/T | -0.026939 | 0.005477 | 0.027612 | 0.011216 | 0.003442 | 0.010423 | 0.010929 | 0.013810 | 0.022907 | 0.027719 | -0.021000 | 0.025609 | 24.192 | No |
| rs12213593 | 6 | 152896250 | A/T | -0.024493 | 0.005030 | 0.029705 | 0.010253 | 0.019897 | 0.009450 | -0.003304 | 0.012603 | -0.003097 | 0.025447 | 0.002386 | 0.023403 | 23.711 | No |
| rs9791485 | 7 | 40253029 | G/A | -0.029601 | 0.006425 | 0.045383 | 0.013285 | 0.012453 | 0.012381 | -0.016255 | 0.016225 | -0.011655 | 0.033292 | 0.039607 | 0.030933 | 21.226 | No |
| rs17165948 | 7 | 93601541 | A/G | -0.039786 | 0.008686 | 0.014818 | 0.017750 | 0.062495 | 0.016322 | 0.010553 | 0.021995 | -0.040470 | 0.044289 | 0.035501 | 0.040692 | 20.981 | No |
| rs6943111 | 7 | 113621296 | T/C | 0.021327 | 0.004379 | -0.026678 | 0.008877 | -0.011893 | 0.008100 | 0.019906 | 0.010968 | -0.040482 | 0.022078 | -0.005482 | 0.020068 | 23.720 | No |
| rs112484790 | 9 | 9150522 | T/C | -0.069284 | 0.013921 | 0.073670 | 0.029669 | 0.066054 | 0.027477 | -0.021984 | 0.035179 | 0.075480 | 0.072292 | -0.004080 | 0.067291 | 24.770 | No |
| rs4791741 | 17 | 8612028 | A/G | -0.023562 | 0.004962 | 0.024768 | 0.010203 | 0.014357 | 0.009336 | 0.005512 | 0.012437 | -0.027117 | 0.025258 | 0.014281 | 0.023131 | 22.548 | No |
| rs140321351 | 17 | 26977569 | T/C | -0.051885 | 0.011055 | 0.030712 | 0.022369 | 0.067965 | 0.021214 | 0.046902 | 0.027658 | -0.012932 | 0.055454 | -0.059048 | 0.051728 | 22.028 | No |

**Table S402:** Hay fever $\rightarrow$ Number of children (11 SNPs, 0 at the stricter selection threshold)

| | | | | Exposure | | | | | | Outcome | | | | | | | |
|---|---|---|---|---|---|---|---|---|---|---|---|---|---|---|---|---|---|
| SNP | Chr | Position (bp) | EA/OA | $\hat{\gamma}_o$ | SE | $\hat{\gamma}_f$ | SE | $\hat{\gamma}_m$ | SE | $\hat{\beta}_o$ | SE | $\hat{\beta}_f$ | SE | $\hat{\beta}_m$ | SE | $F$ | Strict |
| rs58650454 | 1 | 241112599 | G/T | -0.050408 | 0.010681 | 0.069758 | 0.021260 | 0.034110 | 0.019605 | 0.036713 | 0.026410 | -0.016715 | 0.051305 | -0.055151 | 0.047320 | 22.273 | No |
| rs55820630 | 3 | 171679715 | T/G | -0.022608 | 0.004939 | 0.022246 | 0.010145 | 0.016729 | 0.009378 | 0.013157 | 0.012229 | -0.030137 | 0.024620 | 0.000247 | 0.022626 | 20.953 | No |
| rs13181346 | 5 | 65828056 | C/T | -0.023223 | 0.004730 | 0.005139 | 0.009635 | 0.034495 | 0.008816 | 0.020254 | 0.011665 | -0.006099 | 0.023410 | -0.038356 | 0.021310 | 24.105 | No |
| rs2021408 | 6 | 33046726 | C/T | -0.026939 | 0.005477 | 0.027612 | 0.011216 | 0.003442 | 0.010423 | -0.021449 | 0.013552 | 0.033440 | 0.027150 | 0.008066 | 0.025041 | 24.192 | No |
| rs12213593 | 6 | 152896250 | A/T | -0.024493 | 0.005030 | 0.029705 | 0.010253 | 0.019897 | 0.009450 | 0.008313 | 0.012424 | -0.031521 | 0.024932 | 0.018911 | 0.022906 | 23.711 | No |
| rs9791485 | 7 | 40253029 | G/A | -0.029601 | 0.006425 | 0.045383 | 0.013285 | 0.012453 | 0.012381 | -0.001677 | 0.015911 | 0.039667 | 0.032464 | -0.029662 | 0.030146 | 21.226 | No |
| rs17165948 | 7 | 93601541 | A/G | -0.039786 | 0.008686 | 0.014818 | 0.017750 | 0.062495 | 0.016322 | -0.013278 | 0.021467 | -0.054869 | 0.043308 | 0.076091 | 0.039600 | 20.981 | No |
| rs6943111 | 7 | 113621296 | T/C | 0.021327 | 0.004379 | -0.026678 | 0.008877 | -0.011893 | 0.008100 | -0.009081 | 0.010795 | -0.010748 | 0.021533 | 0.026782 | 0.019540 | 23.720 | No |
| rs112484790 | 9 | 9150522 | T/C | -0.069284 | 0.013921 | 0.073670 | 0.029669 | 0.066054 | 0.027477 | 0.050971 | 0.034303 | -0.016261 | 0.070854 | -0.071971 | 0.066162 | 24.770 | No |
| rs4791741 | 17 | 8612028 | A/G | -0.023562 | 0.004962 | 0.024768 | 0.010203 | 0.014357 | 0.009336 | -0.017522 | 0.012240 | -0.001438 | 0.024588 | 0.035428 | 0.022435 | 22.548 | No |
| rs140321351 | 17 | 26977569 | T/C | -0.051885 | 0.011055 | 0.030712 | 0.022369 | 0.067965 | 0.021214 | 0.028740 | 0.027254 | 0.020670 | 0.054344 | -0.052808 | 0.050824 | 22.028 | No |

**Table S403:** Hay fever $\rightarrow$ Self-rated health (11 SNPs, 0 at the stricter selection threshold)

| | | | | Exposure | | | | | | Outcome | | | | | | | |
|---|---|---|---|---|---|---|---|---|---|---|---|---|---|---|---|---|---|
| SNP | Chr | Position (bp) | EA/OA | $\hat{\gamma}_o$ | SE | $\hat{\gamma}_f$ | SE | $\hat{\gamma}_m$ | SE | $\hat{\beta}_o$ | SE | $\hat{\beta}_f$ | SE | $\hat{\beta}_m$ | SE | $F$ | Strict |
| rs58650454 | 1 | 241112599 | G/T | -0.050408 | 0.010681 | 0.069758 | 0.021260 | 0.034110 | 0.019605 | 0.007489 | 0.026550 | -0.041661 | 0.051499 | 0.009908 | 0.047463 | 22.273 | No |
| rs55820630 | 3 | 171679715 | T/G | -0.022608 | 0.004939 | 0.022246 | 0.010145 | 0.016729 | 0.009378 | -0.006319 | 0.012271 | 0.031347 | 0.024701 | -0.020570 | 0.022720 | 20.953 | No |
| rs13181346 | 5 | 65828056 | C/T | -0.023223 | 0.004730 | 0.005139 | 0.009635 | 0.034495 | 0.008816 | 0.011561 | 0.011710 | -0.017044 | 0.023477 | -0.004824 | 0.021383 | 24.105 | No |
| rs2021408 | 6 | 33046726 | C/T | -0.026939 | 0.005477 | 0.027612 | 0.011216 | 0.003442 | 0.010423 | -0.010464 | 0.013611 | 0.006993 | 0.027255 | 0.009489 | 0.025167 | 24.192 | No |
| rs12213593 | 6 | 152896250 | A/T | -0.024493 | 0.005030 | 0.029705 | 0.010253 | 0.019897 | 0.009450 | -0.003087 | 0.012473 | 0.021082 | 0.025013 | -0.020536 | 0.022984 | 23.711 | No |
| rs9791485 | 7 | 40253029 | G/A | -0.029601 | 0.006425 | 0.045383 | 0.013285 | 0.012453 | 0.012381 | -0.019813 | 0.015987 | 0.025508 | 0.032566 | 0.010484 | 0.030262 | 21.226 | No |
| rs17165948 | 7 | 93601541 | A/G | -0.039786 | 0.008686 | 0.014818 | 0.017750 | 0.062495 | 0.016322 | 0.004685 | 0.021566 | -0.019169 | 0.043452 | -0.003611 | 0.039761 | 20.981 | No |
| rs6943111 | 7 | 113621296 | T/C | 0.021327 | 0.004379 | -0.026678 | 0.008877 | -0.011893 | 0.008100 | -0.006998 | 0.010830 | 0.015018 | 0.021607 | -0.010669 | 0.019624 | 23.720 | No |
| rs112484790 | 9 | 9150522 | T/C | -0.069284 | 0.013921 | 0.073670 | 0.029669 | 0.066054 | 0.027477 | 0.019984 | 0.034456 | 0.041577 | 0.070997 | -0.065127 | 0.066196 | 24.770 | No |
| rs4791741 | 17 | 8612028 | A/G | -0.023562 | 0.004962 | 0.024768 | 0.010203 | 0.014357 | 0.009336 | -0.012521 | 0.012277 | 0.024198 | 0.024671 | 0.002311 | 0.022525 | 22.548 | No |
| rs140321351 | 17 | 26977569 | T/C | -0.051885 | 0.011055 | 0.030712 | 0.022369 | 0.067965 | 0.021214 | 0.006832 | 0.027331 | -0.063376 | 0.054440 | 0.036664 | 0.050887 | 22.028 | No |

**Table S404:** Hay fever $\rightarrow$ Subjective well-being (11 SNPs, 0 at the stricter selection threshold)

| | | | | Exposure | | | | | | Outcome | | | | | | | |
|---|---|---|---|---|---|---|---|---|---|---|---|---|---|---|---|---|---|
| SNP | Chr | Position (bp) | EA/OA | $\hat{\gamma}_o$ | SE | $\hat{\gamma}_f$ | SE | $\hat{\gamma}_m$ | SE | $\hat{\beta}_o$ | SE | $\hat{\beta}_f$ | SE | $\hat{\beta}_m$ | SE | $F$ | Strict |
| rs58650454 | 1 | 241112599 | G/T | -0.050408 | 0.010681 | 0.069758 | 0.021260 | 0.034110 | 0.019605 | -0.037801 | 0.044421 | 0.047467 | 0.083598 | 0.017140 | 0.075244 | 22.273 | No |
| rs55820630 | 3 | 171679715 | T/G | -0.022608 | 0.004939 | 0.022246 | 0.010145 | 0.016729 | 0.009378 | -0.052119 | 0.019669 | 0.106162 | 0.038808 | -0.016028 | 0.035799 | 20.953 | No |
| rs13181346 | 5 | 65828056 | C/T | -0.023223 | 0.004730 | 0.005139 | 0.009635 | 0.034495 | 0.008816 | -0.015194 | 0.018640 | -0.006073 | 0.036477 | 0.047592 | 0.034117 | 24.105 | No |
| rs2021408 | 6 | 33046726 | C/T | -0.026939 | 0.005477 | 0.027612 | 0.011216 | 0.003442 | 0.010423 | -0.012637 | 0.022073 | 0.076344 | 0.043930 | -0.058013 | 0.041009 | 24.192 | No |
| rs12213593 | 6 | 152896250 | A/T | -0.024493 | 0.005030 | 0.029705 | 0.010253 | 0.019897 | 0.009450 | 0.012173 | 0.019991 | -0.029840 | 0.039701 | 0.008182 | 0.036924 | 23.711 | No |
| rs9791485 | 7 | 40253029 | G/A | -0.029601 | 0.006425 | 0.045383 | 0.013285 | 0.012453 | 0.012381 | -0.039638 | 0.025474 | 0.053160 | 0.050485 | 0.019521 | 0.047620 | 21.226 | No |
| rs17165948 | 7 | 93601541 | A/G | -0.039786 | 0.008686 | 0.014818 | 0.017750 | 0.062495 | 0.016322 | 0.007430 | 0.034762 | 0.072451 | 0.068681 | -0.087407 | 0.063471 | 20.981 | No |
| rs6943111 | 7 | 113621296 | T/C | 0.021327 | 0.004379 | -0.026678 | 0.008877 | -0.011893 | 0.008100 | -0.023803 | 0.017594 | 0.022035 | 0.034205 | 0.033065 | 0.031321 | 23.720 | No |
| rs112484790 | 9 | 9150522 | T/C | -0.069284 | 0.013921 | 0.073670 | 0.029669 | 0.066054 | 0.027477 | 0.046871 | 0.055889 | 0.006756 | 0.109769 | -0.083050 | 0.105786 | 24.770 | No |
| rs4791741 | 17 | 8612028 | A/G | -0.023562 | 0.004962 | 0.024768 | 0.010203 | 0.014357 | 0.009336 | -0.029198 | 0.019723 | 0.098635 | 0.039517 | -0.037242 | 0.036584 | 22.548 | No |
| rs140321351 | 17 | 26977569 | T/C | -0.051885 | 0.011055 | 0.030712 | 0.022369 | 0.067965 | 0.021214 | -0.014377 | 0.043957 | 0.192208 | 0.084889 | -0.178400 | 0.081088 | 22.028 | No |

**Table S405:** Hay fever $\rightarrow$ Systolic blood pressure (11 SNPs, 0 at the stricter selection threshold)

| | | | | Exposure | | | | | | Outcome | | | | | | | |
|---|---|---|---|---|---|---|---|---|---|---|---|---|---|---|---|---|---|
| SNP | Chr | Position (bp) | EA/OA | $\hat{\gamma}_o$ | SE | $\hat{\gamma}_f$ | SE | $\hat{\gamma}_m$ | SE | $\hat{\beta}_o$ | SE | $\hat{\beta}_f$ | SE | $\hat{\beta}_m$ | SE | $F$ | Strict |
| rs58650454 | 1 | 241112599 | G/T | -0.050408 | 0.010681 | 0.069758 | 0.021260 | 0.034110 | 0.019605 | 0.021330 | 0.026450 | -0.074059 | 0.051904 | 0.051858 | 0.048033 | 22.273 | No |
| rs55820630 | 3 | 171679715 | T/G | -0.022608 | 0.004939 | 0.022246 | 0.010145 | 0.016729 | 0.009378 | 0.008153 | 0.012229 | -0.004925 | 0.024818 | -0.000019 | 0.022853 | 20.953 | No |
| rs13181346 | 5 | 65828056 | C/T | -0.023223 | 0.004730 | 0.005139 | 0.009635 | 0.034495 | 0.008816 | -0.010801 | 0.011676 | 0.000079 | 0.023559 | 0.016072 | 0.021469 | 24.105 | No |
| rs2021408 | 6 | 33046726 | C/T | -0.026939 | 0.005477 | 0.027612 | 0.011216 | 0.003442 | 0.010423 | 0.004997 | 0.013582 | 0.002516 | 0.027472 | -0.001484 | 0.025355 | 24.192 | No |
| rs12213593 | 6 | 152896250 | A/T | -0.024493 | 0.005030 | 0.029705 | 0.010253 | 0.019897 | 0.009450 | 0.004460 | 0.012435 | -0.001042 | 0.025103 | -0.012904 | 0.023092 | 23.711 | No |
| rs9791485 | 7 | 40253029 | G/A | -0.029601 | 0.006425 | 0.045383 | 0.013285 | 0.012453 | 0.012381 | 0.010069 | 0.015968 | 0.002106 | 0.032765 | -0.007674 | 0.030472 | 21.226 | No |
| rs17165948 | 7 | 93601541 | A/G | -0.039786 | 0.008686 | 0.014818 | 0.017750 | 0.062495 | 0.016322 | 0.014919 | 0.021596 | 0.030851 | 0.043511 | -0.053666 | 0.039860 | 20.981 | No |
| rs6943111 | 7 | 113621296 | T/C | 0.021327 | 0.004379 | -0.026678 | 0.008877 | -0.011893 | 0.008100 | 0.000979 | 0.010786 | 0.003925 | 0.021688 | -0.003024 | 0.019705 | 23.720 | No |
| rs112484790 | 9 | 9150522 | T/C | -0.069284 | 0.013921 | 0.073670 | 0.029669 | 0.066054 | 0.027477 | -0.037649 | 0.034516 | 0.176379 | 0.071683 | -0.112120 | 0.066810 | 24.770 | No |
| rs4791741 | 17 | 8612028 | A/G | -0.023562 | 0.004962 | 0.024768 | 0.010203 | 0.014357 | 0.009336 | -0.007015 | 0.012237 | -0.001162 | 0.024854 | 0.017389 | 0.022739 | 22.548 | No |
| rs140321351 | 17 | 26977569 | T/C | -0.051885 | 0.011055 | 0.030712 | 0.022369 | 0.067965 | 0.021214 | 0.014613 | 0.027423 | -0.014952 | 0.054947 | -0.011942 | 0.051360 | 22.028 | No |

### HDL cholesterol

**Table S406:** HDL cholesterol → Age at first birth (33 SNPs, 19 at the stricter selection threshold)

| | | | | Exposure | | | | | | Outcome | | | | | | | |
|---|---|---|---|---|---|---|---|---|---|---|---|---|---|---|---|---|---|
| SNP | Chr | Position (bp) | EA/OA | $\hat{\gamma}_o$ | SE | $\hat{\gamma}_f$ | SE | $\hat{\gamma}_m$ | SE | $\hat{\beta}_o$ | SE | $\hat{\beta}_f$ | SE | $\hat{\beta}_m$ | SE | $F$ | Strict |
| rs9433752 | 1 | 101718276 | A/G | -0.068013 | 0.013555 | 0.092002 | 0.027486 | 0.028284 | 0.025624 | -0.026591 | 0.020001 | 0.008639 | 0.042392 | 0.045309 | 0.039343 | 25.176 | No |
| rs4846914 | 1 | 230295691 | A/G | 0.066701 | 0.010624 | 0.022374 | 0.021342 | -0.021225 | 0.020248 | -0.001966 | 0.015587 | 0.069676 | 0.032444 | -0.049796 | 0.030646 | 39.417 | Yes |
| rs7557067 | 2 | 21208211 | G/A | 0.074588 | 0.012325 | -0.052716 | 0.025192 | 0.025477 | 0.023669 | -0.009105 | 0.017869 | -0.002329 | 0.038621 | 0.018156 | 0.036304 | 36.624 | Yes |
| rs57655227 | 2 | 33703788 | T/C | -0.064548 | 0.013489 | 0.052310 | 0.027339 | 0.066222 | 0.025205 | -0.025538 | 0.019731 | 0.032180 | 0.040884 | 0.025776 | 0.037805 | 22.898 | No |
| rs12620992 | 2 | 46556761 | C/G | -0.051972 | 0.010962 | 0.049252 | 0.022268 | 0.037127 | 0.020276 | 0.005360 | 0.016242 | -0.033395 | 0.034260 | 0.023370 | 0.030937 | 22.478 | No |
| rs4971849 | 2 | 49642745 | G/C | 0.060168 | 0.011835 | -0.049751 | 0.024148 | -0.067179 | 0.022128 | 0.014837 | 0.017485 | -0.000033 | 0.036710 | -0.017357 | 0.033687 | 25.846 | No |
| rs2943635 | 2 | 227077377 | T/C | -0.068758 | 0.011697 | 0.048662 | 0.023499 | -0.001577 | 0.021390 | 0.005459 | 0.017304 | -0.028562 | 0.035877 | 0.008718 | 0.032956 | 34.554 | Yes |
| rs4731702 | 7 | 130433384 | T/C | 0.051245 | 0.010444 | -0.050303 | 0.021134 | 0.017568 | 0.019580 | 0.004879 | 0.015310 | -0.002372 | 0.032436 | -0.011047 | 0.029967 | 24.075 | No |
| rs4240624 | 8 | 9184231 | A/G | 0.105360 | 0.018439 | -0.064099 | 0.036454 | 0.060976 | 0.033916 | -0.016347 | 0.026575 | 0.007940 | 0.054606 | 0.033138 | 0.050536 | 32.650 | Yes |
| rs1801177 | 8 | 19805708 | A/G | -0.256929 | 0.038484 | 0.103647 | 0.078649 | -0.006103 | 0.070856 | 0.036598 | 0.057377 | -0.236117 | 0.112657 | 0.185868 | 0.104175 | 44.572 | Yes |
| rs13702 | 8 | 19824492 | C/T | 0.132776 | 0.011593 | -0.035480 | 0.023366 | 0.033538 | 0.022001 | 0.008449 | 0.017004 | 0.003181 | 0.036178 | -0.007715 | 0.033506 | 131.174 | Yes |
| rs72691630 | 8 | 144297787 | A/G | 0.069190 | 0.013658 | -0.065667 | 0.027853 | 0.006801 | 0.025859 | -0.007932 | 0.020351 | -0.021597 | 0.042591 | 0.028761 | 0.039417 | 25.663 | No |
| rs7024300 | 9 | 107589567 | T/C | 0.146815 | 0.030774 | 0.000041 | 0.063162 | -0.067286 | 0.060584 | -0.005705 | 0.044404 | 0.106976 | 0.095270 | -0.108359 | 0.089760 | 22.760 | No |
| rs3890182 | 9 | 107647655 | A/G | -0.099222 | 0.015690 | -0.015779 | 0.032053 | 0.048271 | 0.029791 | 0.039299 | 0.023215 | -0.047145 | 0.047214 | -0.032968 | 0.043369 | 39.992 | Yes |
| rs2692825 | 10 | 7254272 | A/G | 0.054902 | 0.011104 | -0.082733 | 0.022384 | -0.013632 | 0.020269 | 0.007974 | 0.016368 | -0.088167 | 0.034400 | 0.065685 | 0.031260 | 24.447 | No |
| rs10838687 | 11 | 47312892 | G/T | 0.062381 | 0.012892 | -0.023862 | 0.026340 | 0.001631 | 0.024374 | -0.000224 | 0.018895 | 0.092807 | 0.039856 | -0.085532 | 0.037046 | 23.413 | No |
| rs174535 | 11 | 61551356 | C/T | -0.067173 | 0.010906 | -0.004843 | 0.021940 | 0.010972 | 0.020412 | -0.010658 | 0.015963 | 0.033197 | 0.034210 | -0.013929 | 0.031833 | 37.937 | Yes |
| rs964184 | 11 | 116648917 | C/G | 0.107617 | 0.015283 | 0.024227 | 0.030779 | -0.003468 | 0.028778 | -0.055303 | 0.022481 | 0.071128 | 0.047532 | 0.027672 | 0.044548 | 49.584 | Yes |
| rs10773112 | 12 | 125338529 | T/C | 0.061032 | 0.011552 | -0.014909 | 0.023111 | -0.028098 | 0.021347 | 0.027032 | 0.016998 | -0.028410 | 0.035174 | -0.035579 | 0.032445 | 27.913 | No |
| rs35853021 | 15 | 58680643 | T/G | 0.109185 | 0.010785 | -0.031972 | 0.022055 | 0.046431 | 0.020785 | -0.013021 | 0.015839 | 0.020209 | 0.034139 | 0.010560 | 0.031943 | 102.491 | Yes |
| rs1800588 | 15 | 58723675 | T/C | 0.133179 | 0.012547 | 0.006470 | 0.025863 | -0.004677 | 0.024160 | 0.014348 | 0.018696 | 0.031597 | 0.039793 | -0.055057 | 0.037152 | 112.666 | Yes |
| rs62015780 | 16 | 6079213 | G/A | -0.095865 | 0.019617 | 0.128257 | 0.038823 | 0.046608 | 0.036670 | -0.063028 | 0.029006 | 0.043216 | 0.060905 | 0.075855 | 0.056841 | 23.881 | No |
| rs3764261 | 16 | 56993324 | A/C | 0.252993 | 0.011114 | 0.014434 | 0.022594 | -0.006773 | 0.021160 | 0.006979 | 0.016354 | -0.041451 | 0.034810 | 0.038490 | 0.032497 | 518.175 | Yes |
| rs5880 | 16 | 57015091 | C/G | -0.302936 | 0.022508 | 0.007362 | 0.045371 | 0.015937 | 0.042271 | 0.011398 | 0.032486 | -0.041772 | 0.069163 | 0.017005 | 0.063897 | 181.146 | Yes |
| rs255053 | 16 | 68020492 | A/G | 0.072556 | 0.013784 | -0.026841 | 0.027831 | -0.020397 | 0.025567 | 0.005840 | 0.020129 | -0.091308 | 0.043358 | 0.069956 | 0.040464 | 27.707 | No |
| rs72836561 | 17 | 41926126 | T/C | -0.201481 | 0.030400 | -0.017654 | 0.059675 | 0.044747 | 0.055711 | -0.003931 | 0.044155 | -0.043762 | 0.090397 | 0.068076 | 0.083880 | 43.926 | Yes |
| rs77960347 | 18 | 47109955 | G/A | 0.348165 | 0.046292 | -0.077525 | 0.096937 | 0.008900 | 0.089154 | -0.011691 | 0.065864 | -0.114352 | 0.141441 | 0.090279 | 0.126092 | 56.566 | Yes |
| rs2156552 | 18 | 47181668 | T/A | 0.090049 | 0.013627 | -0.018463 | 0.028135 | 0.027736 | 0.026517 | -0.003900 | 0.020041 | -0.009577 | 0.042706 | 0.020812 | 0.040420 | 43.667 | Yes |
| rs116843064 | 19 | 8429323 | A/G | 0.279099 | 0.038332 | 0.004085 | 0.082511 | -0.091282 | 0.076306 | 0.091393 | 0.056895 | -0.114384 | 0.127406 | -0.033836 | 0.118890 | 53.014 | Yes |
| rs429358 | 19 | 45411941 | C/T | -0.078043 | 0.014318 | 0.043644 | 0.029096 | -0.057728 | 0.027077 | 0.002002 | 0.021055 | 0.058375 | 0.044174 | -0.046966 | 0.041434 | 29.710 | No |
| rs7412 | 19 | 45412079 | T/C | 0.121307 | 0.018900 | -0.070293 | 0.039127 | -0.026686 | 0.036259 | 0.007476 | 0.027926 | 0.028038 | 0.059036 | -0.072576 | 0.055260 | 41.195 | Yes |
| rs35577563 | 19 | 45504349 | G/C | 0.056187 | 0.010854 | -0.025301 | 0.022143 | -0.000898 | 0.020600 | 0.017723 | 0.015929 | -0.023649 | 0.033712 | -0.009656 | 0.031144 | 26.797 | No |
| rs7679 | 20 | 44576502 | C/T | -0.078860 | 0.013247 | 0.018543 | 0.027105 | 0.000259 | 0.025388 | 0.012208 | 0.019596 | -0.056100 | 0.040117 | 0.020374 | 0.037412 | 35.439 | Yes |

**Table S407:** HDL cholesterol → Age at menarche (33 SNPs, 19 at the stricter selection threshold)

| | | | | Exposure | | | | | | Outcome | | | | | | | |
|---|---|---|---|---|---|---|---|---|---|---|---|---|---|---|---|---|---|
| SNP | Chr | Position (bp) | EA/OA | $\hat{\gamma}_o$ | SE | $\hat{\gamma}_f$ | SE | $\hat{\gamma}_m$ | SE | $\hat{\beta}_o$ | SE | $\hat{\beta}_f$ | SE | $\hat{\beta}_m$ | SE | $F$ | Strict |
| rs9433752 | 1 | 101718276 | A/G | -0.068013 | 0.013555 | 0.092002 | 0.027486 | 0.028284 | 0.025624 | 0.001736 | 0.017114 | -0.071721 | 0.034599 | 0.072436 | 0.032080 | 25.176 | No |
| rs4846914 | 1 | 230295691 | A/G | 0.066701 | 0.010624 | 0.022374 | 0.021342 | -0.021225 | 0.020248 | -0.010263 | 0.013401 | 0.014794 | 0.026246 | 0.007488 | 0.024608 | 39.417 | Yes |
| rs7557067 | 2 | 21208211 | G/A | 0.074588 | 0.012325 | -0.052716 | 0.025192 | 0.025477 | 0.023669 | -0.002887 | 0.015457 | -0.022395 | 0.031457 | 0.036582 | 0.029277 | 36.624 | Yes |
| rs57655227 | 2 | 33703788 | T/C | -0.064548 | 0.013489 | 0.052310 | 0.027339 | 0.066222 | 0.025205 | 0.008872 | 0.016927 | -0.020673 | 0.033934 | -0.003623 | 0.031111 | 22.898 | No |
| rs12620992 | 2 | 46556761 | C/G | -0.051972 | 0.010962 | 0.049252 | 0.022268 | 0.037127 | 0.020276 | 0.018098 | 0.013918 | 0.014506 | 0.027553 | -0.038285 | 0.024764 | 22.478 | No |
| rs4971849 | 2 | 49642745 | G/C | 0.060168 | 0.011835 | -0.049751 | 0.024148 | -0.067179 | 0.022128 | -0.001625 | 0.014948 | 0.007806 | 0.030030 | -0.017020 | 0.027131 | 25.846 | No |
| rs2943635 | 2 | 227077377 | T/C | -0.068758 | 0.011697 | 0.048662 | 0.023499 | -0.001577 | 0.021390 | -0.014546 | 0.014819 | 0.022755 | 0.029129 | -0.006042 | 0.026432 | 34.554 | Yes |
| rs4731702 | 7 | 130433384 | T/C | 0.051245 | 0.010444 | -0.050303 | 0.021134 | 0.017568 | 0.019580 | -0.023526 | 0.013165 | -0.002021 | 0.026427 | 0.022404 | 0.024285 | 24.075 | No |
| rs4240624 | 8 | 9184231 | A/G | 0.105360 | 0.018439 | -0.064099 | 0.036454 | 0.060976 | 0.033916 | 0.004488 | 0.023073 | 0.034580 | 0.045296 | -0.037635 | 0.041635 | 32.650 | Yes |
| rs1801177 | 8 | 19805708 | A/G | -0.256929 | 0.038484 | 0.103647 | 0.078649 | -0.006103 | 0.070856 | 0.022516 | 0.049398 | -0.002972 | 0.096035 | -0.028742 | 0.086116 | 44.572 | Yes |
| rs13702 | 8 | 19824492 | C/T | 0.132776 | 0.011593 | -0.035480 | 0.023366 | 0.033538 | 0.022001 | -0.014604 | 0.014640 | 0.033678 | 0.029159 | -0.006983 | 0.027092 | 131.174 | Yes |
| rs72691630 | 8 | 144297787 | A/G | 0.069190 | 0.013658 | -0.065667 | 0.027853 | 0.006801 | 0.025859 | 0.013864 | 0.017279 | -0.035909 | 0.034861 | 0.012164 | 0.032011 | 25.663 | No |
| rs7024300 | 9 | 107589567 | T/C | 0.146815 | 0.030774 | 0.000041 | 0.063162 | -0.067286 | 0.060584 | -0.025947 | 0.038612 | 0.027870 | 0.077942 | 0.038537 | 0.072572 | 22.760 | No |
| rs3890182 | 9 | 107647655 | A/G | -0.099222 | 0.015690 | -0.015779 | 0.032053 | 0.048271 | 0.029791 | 0.003555 | 0.019860 | 0.015349 | 0.039791 | -0.026019 | 0.036196 | 39.992 | Yes |
| rs2692825 | 10 | 7254272 | A/G | 0.054902 | 0.011104 | -0.082733 | 0.022384 | -0.013632 | 0.020269 | 0.011840 | 0.013981 | -0.029764 | 0.028008 | 0.000009 | 0.025241 | 24.447 | No |
| rs10838687 | 11 | 47312892 | G/T | 0.062381 | 0.012892 | -0.023862 | 0.026340 | 0.001631 | 0.024374 | 0.037815 | 0.016237 | -0.022805 | 0.032707 | -0.021824 | 0.030067 | 23.413 | No |
| rs174535 | 11 | 61551356 | C/T | -0.067173 | 0.010906 | -0.004843 | 0.021940 | 0.010972 | 0.020412 | 0.008970 | 0.013703 | -0.000766 | 0.027752 | -0.014849 | 0.025593 | 37.937 | Yes |
| rs964184 | 11 | 116648917 | C/G | 0.107617 | 0.015283 | 0.024227 | 0.030779 | -0.003468 | 0.028778 | -0.003963 | 0.019360 | -0.039227 | 0.038658 | 0.049687 | 0.035889 | 49.584 | Yes |
| rs10773112 | 12 | 125338529 | T/C | 0.061032 | 0.011552 | -0.014909 | 0.023111 | -0.028098 | 0.021347 | 0.013425 | 0.014567 | -0.024475 | 0.028116 | 0.005206 | 0.025935 | 27.913 | No |
| rs35853021 | 15 | 58680643 | T/G | 0.109185 | 0.010785 | -0.031972 | 0.022055 | 0.046431 | 0.020785 | -0.004946 | 0.013544 | 0.026793 | 0.027654 | -0.016746 | 0.025848 | 102.491 | Yes |
| rs1800588 | 15 | 58723675 | T/C | 0.133179 | 0.012547 | 0.006470 | 0.025863 | -0.004677 | 0.024160 | -0.021475 | 0.015912 | 0.029675 | 0.031917 | 0.011654 | 0.029576 | 112.666 | Yes |
| rs62015780 | 16 | 6079213 | G/A | -0.095865 | 0.019617 | 0.128257 | 0.038823 | 0.046608 | 0.036670 | 0.017180 | 0.024936 | -0.017830 | 0.049375 | -0.005051 | 0.046256 | 23.881 | No |
| rs3764261 | 16 | 56993324 | A/C | 0.252993 | 0.011114 | 0.014434 | 0.022594 | -0.006773 | 0.021160 | 0.007479 | 0.014063 | -0.025656 | 0.028111 | 0.012934 | 0.026032 | 518.175 | Yes |
| rs5880 | 16 | 57015091 | C/G | -0.302936 | 0.022508 | 0.007362 | 0.045371 | 0.015937 | 0.042271 | 0.012468 | 0.027912 | -0.086280 | 0.057203 | 0.073044 | 0.052276 | 181.146 | Yes |
| rs255053 | 16 | 68020492 | A/G | 0.072556 | 0.013784 | -0.026841 | 0.027831 | -0.020397 | 0.025567 | -0.003592 | 0.017396 | 0.019953 | 0.034684 | -0.007920 | 0.031680 | 27.707 | No |
| rs72836561 | 17 | 41926126 | T/C | -0.201481 | 0.030400 | -0.017654 | 0.059675 | 0.044747 | 0.055711 | 0.023563 | 0.037343 | -0.057868 | 0.075775 | 0.021984 | 0.069667 | 43.926 | Yes |
| rs77960347 | 18 | 47109955 | G/A | 0.348165 | 0.046292 | -0.077525 | 0.096937 | 0.008900 | 0.089154 | 0.009347 | 0.056767 | -0.195877 | 0.114517 | 0.167344 | 0.104066 | 56.566 | Yes |
| rs2156552 | 18 | 47181668 | T/A | 0.090049 | 0.013627 | -0.018463 | 0.028135 | 0.027736 | 0.026517 | 0.007406 | 0.017229 | -0.004700 | 0.034855 | -0.012561 | 0.032633 | 43.667 | Yes |
| rs116843064 | 19 | 8429323 | A/G | 0.279099 | 0.038332 | 0.004085 | 0.082511 | -0.091282 | 0.076306 | -0.012627 | 0.047951 | -0.045578 | 0.103158 | 0.080092 | 0.094751 | 53.014 | Yes |
| rs429358 | 19 | 45411941 | C/T | -0.078043 | 0.014318 | 0.043644 | 0.029096 | -0.057728 | 0.027077 | 0.011891 | 0.017981 | -0.037896 | 0.035970 | -0.012489 | 0.033244 | 29.710 | No |
| rs7412 | 19 | 45412079 | T/C | 0.121307 | 0.018900 | -0.070293 | 0.039127 | -0.026686 | 0.036259 | -0.005778 | 0.023916 | 0.027818 | 0.048702 | -0.021177 | 0.045224 | 41.195 | Yes |
| rs35577563 | 19 | 45504349 | G/C | 0.056187 | 0.010854 | -0.025301 | 0.022143 | -0.000898 | 0.020600 | 0.003612 | 0.013697 | -0.015327 | 0.027484 | -0.006970 | 0.025217 | 26.797 | No |
| rs7679 | 20 | 44576502 | C/T | -0.078860 | 0.013247 | 0.018543 | 0.027105 | 0.000259 | 0.025388 | -0.023217 | 0.016797 | -0.035805 | 0.033066 | 0.069220 | 0.030885 | 35.439 | Yes |

**Table S408:** HDL cholesterol → Asthma (33 SNPs, 19 at the stricter selection threshold)

| | | | | Exposure | | | | | | Outcome | | | | | | | |
|---|---|---|---|---|---|---|---|---|---|---|---|---|---|---|---|---|---|
| SNP | Chr | Position (bp) | EA/OA | $\hat{\gamma}_o$ | SE | $\hat{\gamma}_f$ | SE | $\hat{\gamma}_m$ | SE | $\hat{\beta}_o$ | SE | $\hat{\beta}_f$ | SE | $\hat{\beta}_m$ | SE | $F$ | Strict |
| rs9433752 | 1 | 101718276 | A/G | -0.068013 | 0.013555 | 0.092002 | 0.027486 | 0.028284 | 0.025624 | 0.000477 | 0.004824 | -0.013789 | 0.009746 | 0.011739 | 0.009054 | 25.176 | No |
| rs4846914 | 1 | 230295691 | A/G | 0.066701 | 0.010624 | 0.022374 | 0.021342 | -0.021225 | 0.020248 | -0.007948 | 0.003774 | 0.001132 | 0.007535 | 0.013486 | 0.007105 | 39.417 | Yes |
| rs7557067 | 2 | 21208211 | G/A | 0.074588 | 0.012325 | -0.052716 | 0.025192 | 0.025477 | 0.023669 | -0.004816 | 0.004374 | -0.000868 | 0.008878 | 0.012562 | 0.008311 | 36.624 | Yes |
| rs57655227 | 2 | 33703788 | T/C | -0.064548 | 0.013489 | 0.052310 | 0.027339 | 0.066222 | 0.025205 | -0.005820 | 0.004775 | 0.015293 | 0.009629 | -0.005355 | 0.008884 | 22.898 | No |
| rs12620992 | 2 | 46556761 | C/G | -0.051972 | 0.010962 | 0.049252 | 0.022268 | 0.037127 | 0.020276 | -0.005916 | 0.003930 | 0.013701 | 0.007874 | -0.001104 | 0.007136 | 22.478 | No |
| rs4971849 | 2 | 49642745 | G/C | 0.060168 | 0.011835 | -0.049751 | 0.024148 | -0.067179 | 0.022128 | -0.003965 | 0.004230 | 0.005588 | 0.008563 | 0.002732 | 0.007808 | 25.846 | No |
| rs2943635 | 2 | 227077377 | T/C | -0.068758 | 0.011697 | 0.048662 | 0.023499 | -0.001577 | 0.021390 | -0.001638 | 0.004177 | -0.000189 | 0.008309 | 0.001087 | 0.007582 | 34.554 | Yes |
| rs4731702 | 7 | 130433384 | T/C | 0.051245 | 0.010444 | -0.050303 | 0.021134 | 0.017568 | 0.019580 | 0.001882 | 0.003700 | -0.002032 | 0.007465 | -0.001896 | 0.006908 | 24.075 | No |
| rs4240624 | 8 | 9184231 | A/G | 0.105360 | 0.018439 | -0.064099 | 0.036454 | 0.060976 | 0.033916 | 0.017250 | 0.006522 | -0.004760 | 0.012888 | -0.037914 | 0.011934 | 32.650 | Yes |
| rs1801177 | 8 | 19805708 | A/G | -0.256929 | 0.038484 | 0.103647 | 0.078649 | -0.006103 | 0.070856 | -0.011812 | 0.013622 | 0.031305 | 0.027357 | -0.005194 | 0.024658 | 44.572 | Yes |
| rs13702 | 8 | 19824492 | C/T | 0.132776 | 0.011593 | -0.035480 | 0.023366 | 0.033538 | 0.022001 | 0.001934 | 0.004103 | 0.008868 | 0.008235 | -0.013392 | 0.007730 | 131.174 | Yes |
| rs72691630 | 8 | 144297787 | A/G | 0.069190 | 0.013658 | -0.065667 | 0.027853 | 0.006801 | 0.025859 | 0.000304 | 0.004877 | 0.006659 | 0.009833 | -0.010156 | 0.009082 | 25.663 | No |
| rs7024300 | 9 | 107589567 | T/C | 0.146815 | 0.030774 | 0.000041 | 0.063162 | -0.067286 | 0.060584 | -0.009415 | 0.010990 | -0.010027 | 0.022096 | 0.031396 | 0.020852 | 22.760 | No |
| rs3890182 | 9 | 107647655 | A/G | -0.099222 | 0.015690 | -0.015779 | 0.032053 | 0.048271 | 0.029791 | 0.003101 | 0.005580 | -0.007488 | 0.011353 | -0.004771 | 0.010513 | 39.992 | Yes |
| rs2692825 | 10 | 7254272 | A/G | 0.054902 | 0.011104 | -0.082733 | 0.022384 | -0.013632 | 0.020269 | 0.001799 | 0.003960 | 0.000120 | 0.007935 | -0.002005 | 0.007183 | 24.447 | No |
| rs10838687 | 11 | 47312892 | G/T | 0.062381 | 0.012892 | -0.023862 | 0.026340 | 0.001631 | 0.024374 | 0.000646 | 0.004580 | 0.000785 | 0.009220 | -0.005844 | 0.008526 | 23.413 | No |
| rs174535 | 11 | 61551356 | C/T | -0.067173 | 0.010906 | -0.004843 | 0.021940 | 0.010972 | 0.020412 | -0.006936 | 0.003871 | 0.008457 | 0.007759 | -0.005034 | 0.007200 | 37.937 | Yes |
| rs964184 | 11 | 116648917 | C/G | 0.107617 | 0.015283 | 0.024227 | 0.030779 | -0.003468 | 0.028778 | 0.008645 | 0.005420 | -0.001547 | 0.010891 | -0.016986 | 0.010161 | 49.584 | Yes |
| rs10773112 | 12 | 125338529 | T/C | 0.061032 | 0.011552 | -0.014909 | 0.023111 | -0.028098 | 0.021347 | -0.000796 | 0.004100 | 0.006391 | 0.008138 | -0.004078 | 0.007525 | 27.913 | No |
| rs35853021 | 15 | 58680643 | T/G | 0.109185 | 0.010785 | -0.031972 | 0.022055 | 0.046431 | 0.020785 | -0.003806 | 0.003836 | 0.009067 | 0.007755 | -0.003574 | 0.007282 | 102.491 | Yes |
| rs1800588 | 15 | 58723675 | T/C | 0.133179 | 0.012547 | 0.006470 | 0.025863 | -0.004677 | 0.024160 | 0.002328 | 0.004461 | -0.011043 | 0.009091 | 0.005825 | 0.008502 | 112.666 | Yes |
| rs62015780 | 16 | 6079213 | G/A | -0.095865 | 0.019617 | 0.128257 | 0.038823 | 0.046608 | 0.036670 | -0.008491 | 0.006962 | 0.009602 | 0.013788 | 0.002431 | 0.013012 | 23.881 | No |
| rs3764261 | 16 | 56993324 | A/C | 0.252993 | 0.011114 | 0.014434 | 0.022594 | -0.006773 | 0.021160 | -0.011697 | 0.003942 | 0.009589 | 0.007965 | 0.010945 | 0.007433 | 518.175 | Yes |
| rs5880 | 16 | 57015091 | C/G | -0.302936 | 0.022508 | 0.007362 | 0.045371 | 0.015937 | 0.042271 | -0.014909 | 0.007965 | 0.018447 | 0.016090 | 0.017955 | 0.014939 | 181.146 | Yes |
| rs255053 | 16 | 68020492 | A/G | 0.072556 | 0.013784 | -0.026841 | 0.027831 | -0.020397 | 0.025567 | -0.006649 | 0.004908 | 0.003770 | 0.009794 | 0.004925 | 0.008989 | 27.707 | No |
| rs72836561 | 17 | 41926126 | T/C | -0.201481 | 0.030400 | -0.017654 | 0.059675 | 0.044747 | 0.055711 | -0.020002 | 0.010626 | -0.003995 | 0.021078 | 0.034652 | 0.019771 | 43.926 | Yes |
| rs77960347 | 18 | 47109955 | G/A | 0.348165 | 0.046292 | -0.077525 | 0.096937 | 0.008900 | 0.089154 | -0.000531 | 0.016445 | -0.018562 | 0.033652 | 0.028532 | 0.030941 | 56.566 | Yes |
| rs2156552 | 18 | 47181668 | T/A | 0.090049 | 0.013627 | -0.018463 | 0.028135 | 0.027736 | 0.026517 | -0.005788 | 0.004834 | 0.016911 | 0.009905 | -0.005175 | 0.009332 | 43.667 | Yes |
| rs116843064 | 19 | 8429323 | A/G | 0.279099 | 0.038332 | 0.004085 | 0.082511 | -0.091282 | 0.076306 | -0.019571 | 0.013460 | 0.036808 | 0.028711 | -0.001485 | 0.026436 | 53.014 | Yes |
| rs429358 | 19 | 45411941 | C/T | -0.078043 | 0.014318 | 0.043644 | 0.029096 | -0.057728 | 0.027077 | -0.007578 | 0.005082 | 0.003581 | 0.010285 | 0.003210 | 0.009568 | 29.710 | No |
| rs7412 | 19 | 45412079 | T/C | 0.121307 | 0.018900 | -0.070293 | 0.039127 | -0.026686 | 0.036259 | 0.000885 | 0.006706 | 0.006185 | 0.013710 | -0.007557 | 0.012735 | 41.195 | Yes |
| rs35577563 | 19 | 45504349 | G/C | 0.056187 | 0.010854 | -0.025301 | 0.022143 | -0.000898 | 0.020600 | -0.000513 | 0.003861 | -0.000479 | 0.007797 | -0.001296 | 0.007231 | 26.797 | No |
| rs7679 | 20 | 44576502 | C/T | -0.078860 | 0.013247 | 0.018543 | 0.027105 | 0.000259 | 0.025388 | -0.000927 | 0.004729 | 0.014490 | 0.009591 | -0.015307 | 0.008981 | 35.439 | Yes |

**Table S409:** HDL cholesterol $\rightarrow$ BMI (33 SNPs, 19 at the stricter selection threshold)

| | | | | Exposure | | | | | | Outcome | | | | | | | |
|---|---|---|---|---|---|---|---|---|---|---|---|---|---|---|---|---|---|
| SNP | Chr | Position (bp) | EA/OA | $\hat{\gamma}_o$ | SE | $\hat{\gamma}_f$ | SE | $\hat{\gamma}_m$ | SE | $\hat{\beta}_o$ | SE | $\hat{\beta}_f$ | SE | $\hat{\beta}_m$ | SE | $F$ | Strict |
| rs9433752 | 1 | 101718276 | A/G | -0.068013 | 0.013555 | 0.092002 | 0.027486 | 0.028284 | 0.025624 | 0.037637 | 0.012521 | -0.040700 | 0.025442 | -0.041317 | 0.023678 | 25.176 | No |
| rs4846914 | 1 | 230295691 | A/G | 0.066701 | 0.010624 | 0.022374 | 0.021342 | -0.021225 | 0.020248 | 0.002647 | 0.009800 | -0.021310 | 0.019704 | -0.000521 | 0.018608 | 39.417 | Yes |
| rs7557067 | 2 | 21208211 | G/A | 0.074588 | 0.012325 | -0.052716 | 0.025192 | 0.025477 | 0.023669 | -0.000050 | 0.011343 | 0.033260 | 0.023178 | -0.023320 | 0.021716 | 36.624 | Yes |
| rs57655227 | 2 | 33703788 | T/C | -0.064548 | 0.013489 | 0.052310 | 0.027339 | 0.066222 | 0.025205 | -0.004445 | 0.012417 | 0.040576 | 0.025164 | -0.044684 | 0.023255 | 22.898 | No |
| rs12620992 | 2 | 46556761 | C/G | -0.051972 | 0.010962 | 0.049252 | 0.022268 | 0.037127 | 0.020276 | 0.007145 | 0.010096 | 0.003364 | 0.020510 | -0.016708 | 0.018655 | 22.478 | No |
| rs4971849 | 2 | 49642745 | G/C | 0.060168 | 0.011835 | -0.049751 | 0.024148 | -0.067179 | 0.022128 | -0.007140 | 0.010909 | 0.010889 | 0.022301 | 0.001844 | 0.020359 | 25.846 | No |
| rs2943635 | 2 | 227077377 | T/C | -0.068758 | 0.011697 | 0.048662 | 0.023499 | -0.001577 | 0.021390 | -0.001002 | 0.010757 | -0.025984 | 0.021657 | 0.023324 | 0.019826 | 34.554 | Yes |
| rs4731702 | 7 | 130433384 | T/C | 0.051245 | 0.010444 | -0.050303 | 0.021134 | 0.017568 | 0.019580 | 0.009537 | 0.009611 | -0.023802 | 0.019509 | 0.024483 | 0.018090 | 24.075 | No |
| rs4240624 | 8 | 9184231 | A/G | 0.105360 | 0.018439 | -0.064099 | 0.036454 | 0.060976 | 0.033916 | 0.024306 | 0.016911 | 0.044361 | 0.033629 | -0.093970 | 0.031221 | 32.650 | Yes |
| rs1801177 | 8 | 19805708 | A/G | -0.256929 | 0.038484 | 0.103647 | 0.078649 | -0.006103 | 0.070856 | 0.083645 | 0.035426 | -0.059773 | 0.071603 | -0.099894 | 0.064510 | 44.572 | Yes |
| rs13702 | 8 | 19824492 | C/T | 0.132776 | 0.011593 | -0.035480 | 0.023366 | 0.033538 | 0.022001 | -0.017522 | 0.010671 | 0.052185 | 0.021513 | -0.027258 | 0.020238 | 131.174 | Yes |
| rs72691630 | 8 | 144297787 | A/G | 0.069190 | 0.013658 | -0.065667 | 0.027853 | 0.006801 | 0.025859 | -0.010470 | 0.012603 | 0.018911 | 0.025670 | -0.009860 | 0.023767 | 25.663 | No |
| rs7024300 | 9 | 107589567 | T/C | 0.146815 | 0.030774 | 0.000041 | 0.063162 | -0.067286 | 0.060584 | 0.024430 | 0.028555 | -0.035485 | 0.057985 | -0.031599 | 0.054770 | 22.760 | No |
| rs3890182 | 9 | 107647655 | A/G | -0.099222 | 0.015690 | -0.015779 | 0.032053 | 0.048271 | 0.029791 | -0.017527 | 0.014491 | 0.053184 | 0.029715 | -0.009078 | 0.027582 | 39.992 | Yes |
| rs2692825 | 10 | 7254272 | A/G | 0.054902 | 0.011104 | -0.082733 | 0.022384 | -0.013632 | 0.020269 | 0.004774 | 0.010179 | 0.016371 | 0.020660 | -0.027169 | 0.018768 | 24.447 | No |
| rs10838687 | 11 | 47312892 | G/T | 0.062381 | 0.012892 | -0.023862 | 0.026340 | 0.001631 | 0.024374 | -0.030771 | 0.011899 | 0.028900 | 0.024099 | 0.011964 | 0.022340 | 23.413 | No |
| rs174535 | 11 | 61551356 | C/T | -0.067173 | 0.010906 | -0.004843 | 0.021940 | 0.010972 | 0.020412 | -0.000449 | 0.010072 | 0.005189 | 0.020294 | 0.004197 | 0.018856 | 37.937 | Yes |
| rs964184 | 11 | 116648917 | C/G | 0.107617 | 0.015283 | 0.024227 | 0.030779 | -0.003468 | 0.028778 | -0.004949 | 0.014078 | 0.011828 | 0.028471 | -0.005610 | 0.026584 | 49.584 | Yes |
| rs10773112 | 12 | 125338529 | T/C | 0.061032 | 0.011552 | -0.014909 | 0.023111 | -0.028098 | 0.021347 | -0.017591 | 0.010658 | 0.041535 | 0.021270 | -0.001410 | 0.019704 | 27.913 | No |
| rs35853021 | 15 | 58680643 | T/G | 0.109185 | 0.010785 | -0.031972 | 0.022055 | 0.046431 | 0.020785 | 0.018841 | 0.009969 | -0.015881 | 0.020278 | -0.018620 | 0.019078 | 102.491 | Yes |
| rs1800588 | 15 | 58723675 | T/C | 0.133179 | 0.012547 | 0.006470 | 0.025863 | -0.004677 | 0.024160 | 0.009111 | 0.011601 | -0.010552 | 0.023784 | -0.008891 | 0.022270 | 112.666 | Yes |
| rs62015780 | 16 | 6079213 | G/A | -0.095865 | 0.019617 | 0.128257 | 0.038823 | 0.046608 | 0.036670 | 0.040864 | 0.018079 | -0.031146 | 0.036042 | -0.045205 | 0.034095 | 23.881 | No |
| rs3764261 | 16 | 56993324 | A/C | 0.252993 | 0.011114 | 0.014434 | 0.022594 | -0.006773 | 0.021160 | -0.018696 | 0.010234 | 0.010924 | 0.020832 | 0.017158 | 0.019448 | 518.175 | Yes |
| rs5880 | 16 | 57015091 | C/G | -0.302936 | 0.022508 | 0.007362 | 0.045371 | 0.015937 | 0.042271 | 0.023354 | 0.020707 | -0.022757 | 0.042183 | -0.012398 | 0.039282 | 181.146 | Yes |
| rs255053 | 16 | 68020492 | A/G | 0.072556 | 0.013784 | -0.026841 | 0.027831 | -0.020397 | 0.025567 | -0.019021 | 0.012684 | 0.044851 | 0.025579 | -0.002947 | 0.023547 | 27.707 | No |
| rs72836561 | 17 | 41926126 | T/C | -0.201481 | 0.030400 | -0.017654 | 0.059675 | 0.044747 | 0.055711 | -0.016806 | 0.027679 | -0.033410 | 0.055141 | 0.037282 | 0.051758 | 43.926 | Yes |
| rs77960347 | 18 | 47109955 | G/A | 0.348165 | 0.046292 | -0.077525 | 0.096937 | 0.008900 | 0.089154 | -0.036046 | 0.042567 | 0.026419 | 0.087958 | 0.067444 | 0.081147 | 56.566 | Yes |
| rs2156552 | 18 | 47181668 | T/A | 0.090049 | 0.013627 | -0.018463 | 0.028135 | 0.027736 | 0.026517 | 0.000626 | 0.012545 | 0.023116 | 0.025903 | -0.011048 | 0.024457 | 43.667 | Yes |
| rs116843064 | 19 | 8429323 | A/G | 0.279099 | 0.038332 | 0.004085 | 0.082511 | -0.091282 | 0.076306 | 0.032447 | 0.034962 | -0.000699 | 0.075108 | -0.037369 | 0.069050 | 53.014 | Yes |
| rs429358 | 19 | 45411941 | C/T | -0.078043 | 0.014318 | 0.043644 | 0.029096 | -0.057728 | 0.027077 | -0.022410 | 0.013217 | -0.031414 | 0.026884 | 0.034541 | 0.025073 | 29.710 | No |
| rs7412 | 19 | 45412079 | T/C | 0.121307 | 0.018900 | -0.070293 | 0.039127 | -0.026686 | 0.036259 | 0.028611 | 0.017459 | 0.045392 | 0.035904 | -0.059544 | 0.033339 | 41.195 | Yes |
| rs35577563 | 19 | 45504349 | G/C | 0.056187 | 0.010854 | -0.025301 | 0.022143 | -0.000898 | 0.020600 | -0.004392 | 0.010010 | 0.005445 | 0.020394 | -0.009837 | 0.018935 | 26.797 | No |
| rs7679 | 20 | 44576502 | C/T | -0.078860 | 0.013247 | 0.018543 | 0.027105 | 0.000259 | 0.025388 | -0.004088 | 0.012300 | 0.011636 | 0.025116 | -0.015621 | 0.023528 | 35.439 | Yes |

**Table S410:** HDL cholesterol → Cigarettes per day (33 SNPs, 19 at the stricter selection threshold)

| | | | | Exposure | | | | | | Outcome | | | | | | | |
|---|---|---|---|---|---|---|---|---|---|---|---|---|---|---|---|---|---|
| SNP | Chr | Position (bp) | EA/OA | $\hat{\gamma}_o$ | SE | $\hat{\gamma}_f$ | SE | $\hat{\gamma}_m$ | SE | $\hat{\beta}_o$ | SE | $\hat{\beta}_f$ | SE | $\hat{\beta}_m$ | SE | $F$ | Strict |
| rs9433752 | 1 | 101718276 | A/G | -0.068013 | 0.013555 | 0.092002 | 0.027486 | 0.028284 | 0.025624 | -0.026857 | 0.023284 | 0.022552 | 0.050286 | 0.014147 | 0.046560 | 25.176 | No |
| rs4846914 | 1 | 230295691 | A/G | 0.066701 | 0.010624 | 0.022374 | 0.021342 | -0.021225 | 0.020248 | 0.003179 | 0.018378 | 0.020246 | 0.039152 | -0.043788 | 0.036620 | 39.417 | Yes |
| rs7557067 | 2 | 21208211 | G/A | 0.074588 | 0.012325 | -0.052716 | 0.025192 | 0.025477 | 0.023669 | 0.001373 | 0.021090 | 0.007820 | 0.044633 | -0.013437 | 0.041902 | 36.624 | Yes |
| rs57655227 | 2 | 33703788 | T/C | -0.064548 | 0.013489 | 0.052310 | 0.027339 | 0.066222 | 0.025205 | -0.034667 | 0.023127 | 0.031787 | 0.049538 | 0.042554 | 0.045429 | 22.898 | No |
| rs12620992 | 2 | 46556761 | C/G | -0.051972 | 0.010962 | 0.049252 | 0.022268 | 0.037127 | 0.020276 | 0.023866 | 0.018847 | -0.008019 | 0.040225 | -0.052686 | 0.036511 | 22.478 | No |
| rs4971849 | 2 | 49642745 | G/C | 0.060168 | 0.011835 | -0.049751 | 0.024148 | -0.067179 | 0.022128 | 0.027364 | 0.020198 | -0.062006 | 0.043924 | 0.002745 | 0.040054 | 25.846 | No |
| rs2943635 | 2 | 227077377 | T/C | -0.068758 | 0.011697 | 0.048662 | 0.023499 | -0.001577 | 0.021390 | 0.027363 | 0.020208 | -0.042202 | 0.042942 | -0.005419 | 0.038989 | 34.554 | Yes |
| rs4731702 | 7 | 130433384 | T/C | 0.051245 | 0.010444 | -0.050303 | 0.021134 | 0.017568 | 0.019580 | 0.013582 | 0.017842 | -0.035563 | 0.037830 | -0.008633 | 0.034765 | 24.075 | No |
| rs4240624 | 8 | 9184231 | A/G | 0.105360 | 0.018439 | -0.064099 | 0.036454 | 0.060976 | 0.033916 | 0.003393 | 0.031532 | -0.067515 | 0.067098 | 0.064588 | 0.060644 | 32.650 | Yes |
| rs1801177 | 8 | 19805708 | A/G | -0.256929 | 0.038484 | 0.103647 | 0.078649 | -0.006103 | 0.070856 | 0.030848 | 0.067503 | -0.038387 | 0.141327 | -0.034998 | 0.121581 | 44.572 | Yes |
| rs13702 | 8 | 19824492 | C/T | 0.132776 | 0.011593 | -0.035480 | 0.023366 | 0.033538 | 0.022001 | -0.050630 | 0.019943 | 0.048742 | 0.041787 | 0.038559 | 0.039599 | 131.174 | Yes |
| rs72691630 | 8 | 144297787 | A/G | 0.069190 | 0.013658 | -0.065667 | 0.027853 | 0.006801 | 0.025859 | -0.007863 | 0.023421 | 0.000998 | 0.050058 | 0.010056 | 0.046473 | 25.663 | No |
| rs7024300 | 9 | 107589567 | T/C | 0.146815 | 0.030774 | 0.000041 | 0.063162 | -0.067286 | 0.060584 | 0.015651 | 0.055077 | 0.008245 | 0.117031 | -0.061832 | 0.106436 | 22.760 | No |
| rs3890182 | 9 | 107647655 | A/G | -0.099222 | 0.015690 | -0.015779 | 0.032053 | 0.048271 | 0.029791 | -0.019423 | 0.027181 | 0.000079 | 0.058503 | 0.034802 | 0.053785 | 39.992 | Yes |
| rs2692825 | 10 | 7254272 | A/G | 0.054902 | 0.011104 | -0.082733 | 0.022384 | -0.013632 | 0.020269 | 0.023607 | 0.019197 | -0.071796 | 0.041902 | 0.027554 | 0.037602 | 24.447 | No |
| rs10838687 | 11 | 47312892 | G/T | 0.062381 | 0.012892 | -0.023862 | 0.026340 | 0.001631 | 0.024374 | -0.006515 | 0.022297 | -0.024316 | 0.046926 | 0.043395 | 0.043280 | 23.413 | No |
| rs174535 | 11 | 61551356 | C/T | -0.067173 | 0.010906 | -0.004843 | 0.021940 | 0.010972 | 0.020412 | -0.022354 | 0.018631 | 0.060855 | 0.040157 | -0.032858 | 0.037483 | 37.937 | Yes |
| rs964184 | 11 | 116648917 | C/G | 0.107617 | 0.015283 | 0.024227 | 0.030779 | -0.003468 | 0.028778 | 0.025964 | 0.026606 | 0.042787 | 0.055818 | -0.105696 | 0.051770 | 49.584 | Yes |
| rs10773112 | 12 | 125338529 | T/C | 0.061032 | 0.011552 | -0.014909 | 0.023111 | -0.028098 | 0.021347 | -0.002294 | 0.020127 | -0.000379 | 0.041269 | 0.002448 | 0.038499 | 27.913 | No |
| rs35853021 | 15 | 58680643 | T/G | 0.109185 | 0.010785 | -0.031972 | 0.022055 | 0.046431 | 0.020785 | -0.012936 | 0.018478 | 0.020914 | 0.039551 | 0.003082 | 0.037126 | 102.491 | Yes |
| rs1800588 | 15 | 58723675 | T/C | 0.133179 | 0.012547 | 0.006470 | 0.025863 | -0.004677 | 0.024160 | 0.000597 | 0.021381 | -0.053956 | 0.046734 | 0.049112 | 0.043833 | 112.666 | Yes |
| rs62015780 | 16 | 6079213 | G/A | -0.095865 | 0.019617 | 0.128257 | 0.038823 | 0.046608 | 0.036670 | -0.007068 | 0.034113 | -0.062811 | 0.070483 | 0.066044 | 0.066438 | 23.881 | No |
| rs3764261 | 16 | 56993324 | A/C | 0.252993 | 0.011114 | 0.014434 | 0.022594 | -0.006773 | 0.021160 | -0.005064 | 0.019237 | 0.021277 | 0.041893 | -0.016130 | 0.039063 | 518.175 | Yes |
| rs5880 | 16 | 57015091 | C/G | -0.302936 | 0.022508 | 0.007362 | 0.045371 | 0.015937 | 0.042271 | 0.018099 | 0.038005 | -0.031586 | 0.079290 | -0.007083 | 0.074663 | 181.146 | Yes |
| rs255053 | 16 | 68020492 | A/G | 0.072556 | 0.013784 | -0.026841 | 0.027831 | -0.020397 | 0.025567 | 0.002548 | 0.023666 | -0.010122 | 0.049952 | -0.007592 | 0.045776 | 27.707 | No |
| rs72836561 | 17 | 41926126 | T/C | -0.201481 | 0.030400 | -0.017654 | 0.059675 | 0.044747 | 0.055711 | -0.015014 | 0.051204 | -0.083078 | 0.110430 | 0.111034 | 0.099574 | 43.926 | Yes |
| rs77960347 | 18 | 47109955 | G/A | 0.348165 | 0.046292 | -0.077525 | 0.096937 | 0.008900 | 0.089154 | -0.190195 | 0.083932 | 0.137723 | 0.184144 | 0.257625 | 0.177515 | 56.566 | Yes |
| rs2156552 | 18 | 47181668 | T/A | 0.090049 | 0.013627 | -0.018463 | 0.028135 | 0.027736 | 0.026517 | -0.008387 | 0.023465 | -0.078556 | 0.051576 | 0.076656 | 0.048763 | 43.667 | Yes |
| rs116843064 | 19 | 8429323 | A/G | 0.279099 | 0.038332 | 0.004085 | 0.082511 | -0.091282 | 0.076306 | -0.007719 | 0.062547 | -0.106425 | 0.129765 | 0.141332 | 0.113894 | 53.014 | Yes |
| rs429358 | 19 | 45411941 | C/T | -0.078043 | 0.014318 | 0.043644 | 0.029096 | -0.057728 | 0.027077 | -0.035880 | 0.024526 | 0.025516 | 0.051946 | 0.044635 | 0.048448 | 29.710 | No |
| rs7412 | 19 | 45412079 | T/C | 0.121307 | 0.018900 | -0.070293 | 0.039127 | -0.026686 | 0.036259 | 0.048232 | 0.032566 | -0.064632 | 0.070198 | -0.015307 | 0.064118 | 41.195 | Yes |
| rs35577563 | 19 | 45504349 | G/C | 0.056187 | 0.010854 | -0.025301 | 0.022143 | -0.000898 | 0.020600 | 0.010437 | 0.018696 | -0.044855 | 0.039983 | 0.023076 | 0.036750 | 26.797 | No |
| rs7679 | 20 | 44576502 | C/T | -0.078860 | 0.013247 | 0.018543 | 0.027105 | 0.000259 | 0.025388 | 0.001521 | 0.022782 | -0.035399 | 0.050894 | 0.040983 | 0.047368 | 35.439 | Yes |

**Table S411:** HDL cholesterol → Cognitive performance (33 SNPs, 19 at the stricter selection threshold)

| | | | | Exposure | | | | | | Outcome | | | | | | | |
|---|---|---|---|---|---|---|---|---|---|---|---|---|---|---|---|---|---|
| SNP | Chr | Position (bp) | EA/OA | $\hat{\gamma}_o$ | SE | $\hat{\gamma}_f$ | SE | $\hat{\gamma}_m$ | SE | $\hat{\beta}_o$ | SE | $\hat{\beta}_f$ | SE | $\hat{\beta}_m$ | SE | $F$ | Strict |
| rs9433752 | 1 | 101718276 | A/G | -0.068013 | 0.013555 | 0.092002 | 0.027486 | 0.028284 | 0.025624 | -0.007557 | 0.020296 | -0.048418 | 0.039779 | 0.073681 | 0.037468 | 25.176 | No |
| rs4846914 | 1 | 230295691 | A/G | 0.066701 | 0.010624 | 0.022374 | 0.021342 | -0.021225 | 0.020248 | 0.020343 | 0.015866 | -0.041669 | 0.031305 | 0.000978 | 0.029655 | 39.417 | Yes |
| rs7557067 | 2 | 21208211 | G/A | 0.074588 | 0.012325 | -0.052716 | 0.025192 | 0.025477 | 0.023669 | 0.004936 | 0.018182 | -0.026025 | 0.036505 | 0.024774 | 0.034607 | 36.624 | Yes |
| rs57655227 | 2 | 33703788 | T/C | -0.064548 | 0.013489 | 0.052310 | 0.027339 | 0.066222 | 0.025205 | -0.007545 | 0.019780 | 0.074774 | 0.039940 | -0.045913 | 0.036562 | 22.898 | No |
| rs12620992 | 2 | 46556761 | C/G | -0.051972 | 0.010962 | 0.049252 | 0.022268 | 0.037127 | 0.020276 | 0.001279 | 0.016251 | -0.031663 | 0.032376 | 0.038837 | 0.029525 | 22.478 | No |
| rs4971849 | 2 | 49642745 | G/C | 0.060168 | 0.011835 | -0.049751 | 0.024148 | -0.067179 | 0.022128 | 0.002153 | 0.017591 | -0.020786 | 0.035102 | 0.025641 | 0.032208 | 25.846 | No |
| rs2943635 | 2 | 227077377 | T/C | -0.068758 | 0.011697 | 0.048662 | 0.023499 | -0.001577 | 0.021390 | -0.014836 | 0.017390 | 0.038299 | 0.033951 | -0.012521 | 0.031293 | 34.554 | Yes |
| rs4731702 | 7 | 130433384 | T/C | 0.051245 | 0.010444 | -0.050303 | 0.021134 | 0.017568 | 0.019580 | -0.022448 | 0.015492 | 0.025401 | 0.030996 | 0.011099 | 0.028853 | 24.075 | No |
| rs4240624 | 8 | 9184231 | A/G | 0.105360 | 0.018439 | -0.064099 | 0.036454 | 0.060976 | 0.033916 | 0.002604 | 0.026595 | 0.053245 | 0.053466 | -0.059391 | 0.049763 | 32.650 | Yes |
| rs1801177 | 8 | 19805708 | A/G | -0.256929 | 0.038484 | 0.103647 | 0.078649 | -0.006103 | 0.070856 | -0.036712 | 0.058447 | -0.090654 | 0.117338 | 0.161423 | 0.107046 | 44.572 | Yes |
| rs13702 | 8 | 19824492 | C/T | 0.132776 | 0.011593 | -0.035480 | 0.023366 | 0.033538 | 0.022001 | 0.008210 | 0.017201 | 0.052276 | 0.034102 | -0.063442 | 0.032257 | 131.174 | Yes |
| rs72691630 | 8 | 144297787 | A/G | 0.069190 | 0.013658 | -0.065667 | 0.027853 | 0.006801 | 0.025859 | -0.006923 | 0.020197 | 0.000450 | 0.040574 | 0.018226 | 0.037986 | 25.663 | No |
| rs7024300 | 9 | 107589567 | T/C | 0.146815 | 0.030774 | 0.000041 | 0.063162 | -0.067286 | 0.060584 | -0.086224 | 0.045502 | 0.036066 | 0.088795 | 0.163031 | 0.086478 | 22.760 | No |
| rs3890182 | 9 | 107647655 | A/G | -0.099222 | 0.015690 | -0.015779 | 0.032053 | 0.048271 | 0.029791 | 0.007112 | 0.023225 | 0.007184 | 0.045775 | -0.036813 | 0.042837 | 39.992 | Yes |
| rs2692825 | 10 | 7254272 | A/G | 0.054902 | 0.011104 | -0.082733 | 0.022384 | -0.013632 | 0.020269 | 0.012643 | 0.016496 | -0.014209 | 0.032459 | -0.006604 | 0.029648 | 24.447 | No |
| rs10838687 | 11 | 47312892 | G/T | 0.062381 | 0.012892 | -0.023862 | 0.026340 | 0.001631 | 0.024374 | 0.030679 | 0.019119 | -0.041378 | 0.038132 | 0.014164 | 0.035662 | 23.413 | No |
| rs174535 | 11 | 61551356 | C/T | -0.067173 | 0.010906 | -0.004843 | 0.021940 | 0.010972 | 0.020412 | 0.029159 | 0.016132 | -0.017954 | 0.031846 | -0.010706 | 0.029800 | 37.937 | Yes |
| rs964184 | 11 | 116648917 | C/G | 0.107617 | 0.015283 | 0.024227 | 0.030779 | -0.003468 | 0.028778 | 0.002564 | 0.022836 | -0.015011 | 0.045054 | -0.016940 | 0.042080 | 49.584 | Yes |
| rs10773112 | 12 | 125338529 | T/C | 0.061032 | 0.011552 | -0.014909 | 0.023111 | -0.028098 | 0.021347 | 0.000119 | 0.017041 | 0.002451 | 0.033361 | -0.004958 | 0.031105 | 27.913 | No |
| rs35853021 | 15 | 58680643 | T/G | 0.109185 | 0.010785 | -0.031972 | 0.022055 | 0.046431 | 0.020785 | -0.006593 | 0.016131 | -0.027146 | 0.032837 | 0.040871 | 0.031092 | 102.491 | Yes |
| rs1800588 | 15 | 58723675 | T/C | 0.133179 | 0.012547 | 0.006470 | 0.025863 | -0.004677 | 0.024160 | -0.039134 | 0.018601 | 0.063110 | 0.037463 | 0.017729 | 0.035334 | 112.666 | Yes |
| rs62015780 | 16 | 6079213 | G/A | -0.095865 | 0.019617 | 0.128257 | 0.038823 | 0.046608 | 0.036670 | -0.005349 | 0.028622 | 0.053333 | 0.056711 | -0.036095 | 0.053407 | 23.881 | No |
| rs3764261 | 16 | 56993324 | A/C | 0.252993 | 0.011114 | 0.014434 | 0.022594 | -0.006773 | 0.021160 | -0.001526 | 0.016600 | 0.056486 | 0.033428 | -0.055841 | 0.031016 | 518.175 | Yes |
| rs5880 | 16 | 57015091 | C/G | -0.302936 | 0.022508 | 0.007362 | 0.045371 | 0.015937 | 0.042271 | 0.005465 | 0.033615 | -0.034300 | 0.067736 | 0.003262 | 0.063218 | 181.146 | Yes |
| rs255053 | 16 | 68020492 | A/G | 0.072556 | 0.013784 | -0.026841 | 0.027831 | -0.020397 | 0.025567 | -0.000267 | 0.020480 | -0.021591 | 0.040988 | -0.011774 | 0.037830 | 27.707 | No |
| rs72836561 | 17 | 41926126 | T/C | -0.201481 | 0.030400 | -0.017654 | 0.059675 | 0.044747 | 0.055711 | -0.017928 | 0.044789 | 0.122151 | 0.087304 | -0.058192 | 0.083927 | 43.926 | Yes |
| rs77960347 | 18 | 47109955 | G/A | 0.348165 | 0.046292 | -0.077525 | 0.096937 | 0.008900 | 0.089154 | -0.066619 | 0.067395 | -0.017336 | 0.140885 | 0.138886 | 0.130808 | 56.566 | Yes |
| rs2156552 | 18 | 47181668 | T/A | 0.090049 | 0.013627 | -0.018463 | 0.028135 | 0.027736 | 0.026517 | -0.017674 | 0.020516 | -0.032180 | 0.041063 | 0.051803 | 0.039297 | 43.667 | Yes |
| rs116843064 | 19 | 8429323 | A/G | 0.279099 | 0.038332 | 0.004085 | 0.082511 | -0.091282 | 0.076306 | 0.041563 | 0.056276 | -0.026534 | 0.118831 | -0.020285 | 0.104601 | 53.014 | Yes |
| rs429358 | 19 | 45411941 | C/T | -0.078043 | 0.014318 | 0.043644 | 0.029096 | -0.057728 | 0.027077 | 0.001377 | 0.021254 | -0.013796 | 0.042335 | -0.003599 | 0.039876 | 29.710 | No |
| rs7412 | 19 | 45412079 | T/C | 0.121307 | 0.018900 | -0.070293 | 0.039127 | -0.026686 | 0.036259 | -0.005748 | 0.028625 | -0.004358 | 0.057288 | 0.008741 | 0.054304 | 41.195 | Yes |
| rs35577563 | 19 | 45504349 | G/C | 0.056187 | 0.010854 | -0.025301 | 0.022143 | -0.000898 | 0.020600 | 0.039387 | 0.016020 | -0.114745 | 0.032403 | 0.024462 | 0.030441 | 26.797 | No |
| rs7679 | 20 | 44576502 | C/T | -0.078860 | 0.013247 | 0.018543 | 0.027105 | 0.000259 | 0.025388 | -0.002847 | 0.019882 | 0.042183 | 0.039953 | -0.053167 | 0.037216 | 35.439 | Yes |

**Table S412:** HDL cholesterol $\rightarrow$ Depressive symptoms (33 SNPs, 19 at the stricter selection threshold)

| | | | | Exposure | | | | | | Outcome | | | | | | | |
|---|---|---|---|---|---|---|---|---|---|---|---|---|---|---|---|---|---|
| SNP | Chr | Position (bp) | EA/OA | $\hat{\gamma}_o$ | SE | $\hat{\gamma}_f$ | SE | $\hat{\gamma}_m$ | SE | $\hat{\beta}_o$ | SE | $\hat{\beta}_f$ | SE | $\hat{\beta}_m$ | SE | $F$ | Strict |
| rs9433752 | 1 | 101718276 | A/G | -0.068013 | 0.013555 | 0.092002 | 0.027486 | 0.028284 | 0.025624 | 0.012048 | 0.013422 | 0.004874 | 0.027108 | -0.028937 | 0.025166 | 25.176 | No |
| rs4846914 | 1 | 230295691 | A/G | 0.066701 | 0.010624 | 0.022374 | 0.021342 | -0.021225 | 0.020248 | -0.000724 | 0.010488 | -0.011633 | 0.020947 | 0.004980 | 0.019781 | 39.417 | Yes |
| rs7557067 | 2 | 21208211 | G/A | 0.074588 | 0.012325 | -0.052716 | 0.025192 | 0.025477 | 0.023669 | -0.015975 | 0.012173 | 0.041731 | 0.024652 | -0.006074 | 0.023085 | 36.624 | Yes |
| rs57655227 | 2 | 33703788 | T/C | -0.064548 | 0.013489 | 0.052310 | 0.027339 | 0.066222 | 0.025205 | 0.005664 | 0.013272 | -0.027301 | 0.026750 | 0.013753 | 0.024757 | 22.898 | No |
| rs12620992 | 2 | 46556761 | C/G | -0.051972 | 0.010962 | 0.049252 | 0.022268 | 0.037127 | 0.020276 | 0.006762 | 0.010925 | 0.025381 | 0.021915 | -0.038346 | 0.019886 | 22.478 | No |
| rs4971849 | 2 | 49642745 | G/C | 0.060168 | 0.011835 | -0.049751 | 0.024148 | -0.067179 | 0.022128 | -0.002804 | 0.011764 | -0.034707 | 0.023761 | 0.037973 | 0.021671 | 25.846 | No |
| rs2943635 | 2 | 227077377 | T/C | -0.068758 | 0.011697 | 0.048662 | 0.023499 | -0.001577 | 0.021390 | 0.010477 | 0.011613 | -0.016869 | 0.023132 | -0.002475 | 0.021120 | 34.554 | Yes |
| rs4731702 | 7 | 130433384 | T/C | 0.051245 | 0.010444 | -0.050303 | 0.021134 | 0.017568 | 0.019580 | 0.010748 | 0.010283 | -0.025164 | 0.020730 | -0.000089 | 0.019151 | 24.075 | No |
| rs4240624 | 8 | 9184231 | A/G | 0.105360 | 0.018439 | -0.064099 | 0.036454 | 0.060976 | 0.033916 | 0.042436 | 0.018079 | -0.044813 | 0.035781 | -0.027173 | 0.033213 | 32.650 | Yes |
| rs1801177 | 8 | 19805708 | A/G | -0.256929 | 0.038484 | 0.103647 | 0.078649 | -0.006103 | 0.070856 | 0.003071 | 0.037604 | 0.057694 | 0.075602 | -0.055272 | 0.067917 | 44.572 | Yes |
| rs13702 | 8 | 19824492 | C/T | 0.132776 | 0.011593 | -0.035480 | 0.023366 | 0.033538 | 0.022001 | -0.019639 | 0.011390 | 0.032748 | 0.022935 | -0.000016 | 0.021494 | 131.174 | Yes |
| rs72691630 | 8 | 144297787 | A/G | 0.069190 | 0.013658 | -0.065667 | 0.027853 | 0.006801 | 0.025859 | 0.002656 | 0.013537 | 0.026730 | 0.027305 | -0.028387 | 0.025199 | 25.663 | No |
| rs7024300 | 9 | 107589567 | T/C | 0.146815 | 0.030774 | 0.000041 | 0.063162 | -0.067286 | 0.060584 | -0.016783 | 0.030565 | 0.020984 | 0.061435 | 0.003137 | 0.058120 | 22.760 | No |
| rs3890182 | 9 | 107647655 | A/G | -0.099222 | 0.015690 | -0.015779 | 0.032053 | 0.048271 | 0.029791 | -0.035836 | 0.015542 | 0.045501 | 0.031615 | 0.022581 | 0.029353 | 39.992 | Yes |
| rs2692825 | 10 | 7254272 | A/G | 0.054902 | 0.011104 | -0.082733 | 0.022384 | -0.013632 | 0.020269 | -0.004300 | 0.011003 | 0.056286 | 0.022023 | -0.042773 | 0.019926 | 24.447 | No |
| rs10838687 | 11 | 47312892 | G/T | 0.062381 | 0.012892 | -0.023862 | 0.026340 | 0.001631 | 0.024374 | -0.000358 | 0.012751 | -0.030460 | 0.025608 | 0.026029 | 0.023724 | 23.413 | No |
| rs174535 | 11 | 61551356 | C/T | -0.067173 | 0.010906 | -0.004843 | 0.021940 | 0.010972 | 0.020412 | 0.001220 | 0.010786 | 0.010831 | 0.021577 | -0.009296 | 0.019991 | 37.937 | Yes |
| rs964184 | 11 | 116648917 | C/G | 0.107617 | 0.015283 | 0.024227 | 0.030779 | -0.003468 | 0.028778 | -0.000595 | 0.014997 | -0.017737 | 0.030129 | 0.021110 | 0.028059 | 49.584 | Yes |
| rs10773112 | 12 | 125338529 | T/C | 0.061032 | 0.011552 | -0.014909 | 0.023111 | -0.028098 | 0.021347 | 0.011437 | 0.011420 | -0.046911 | 0.022620 | 0.025978 | 0.020982 | 27.913 | No |
| rs35853021 | 15 | 58680643 | T/G | 0.109185 | 0.010785 | -0.031972 | 0.022055 | 0.046431 | 0.020785 | -0.020139 | 0.010678 | 0.028315 | 0.021577 | 0.012193 | 0.020276 | 102.491 | Yes |
| rs1800588 | 15 | 58723675 | T/C | 0.133179 | 0.012547 | 0.006470 | 0.025863 | -0.004677 | 0.024160 | 0.005091 | 0.012415 | 0.000995 | 0.025338 | -0.011495 | 0.023672 | 112.666 | Yes |
| rs62015780 | 16 | 6079213 | G/A | -0.095865 | 0.019617 | 0.128257 | 0.038823 | 0.046608 | 0.036670 | 0.000214 | 0.019400 | 0.023810 | 0.038274 | -0.029990 | 0.036090 | 23.881 | No |
| rs3764261 | 16 | 56993324 | A/C | 0.252993 | 0.011114 | 0.014434 | 0.022594 | -0.006773 | 0.021160 | 0.013130 | 0.010966 | -0.015728 | 0.022240 | -0.013498 | 0.020687 | 518.175 | Yes |
| rs5880 | 16 | 57015091 | C/G | -0.302936 | 0.022508 | 0.007362 | 0.045371 | 0.015937 | 0.042271 | 0.027124 | 0.022171 | -0.052900 | 0.044707 | 0.024505 | 0.041730 | 181.146 | Yes |
| rs255053 | 16 | 68020492 | A/G | 0.072556 | 0.013784 | -0.026841 | 0.027831 | -0.020397 | 0.025567 | -0.016551 | 0.013702 | 0.030611 | 0.027289 | 0.014118 | 0.025029 | 27.707 | No |
| rs72836561 | 17 | 41926126 | T/C | -0.201481 | 0.030400 | -0.017654 | 0.059675 | 0.044747 | 0.055711 | 0.046967 | 0.029460 | -0.070518 | 0.058375 | -0.021503 | 0.054707 | 43.926 | Yes |
| rs77960347 | 18 | 47109955 | G/A | 0.348165 | 0.046292 | -0.077525 | 0.096937 | 0.008900 | 0.089154 | 0.020842 | 0.045798 | -0.036333 | 0.094095 | 0.000906 | 0.086139 | 56.566 | Yes |
| rs2156552 | 18 | 47181668 | T/A | 0.090049 | 0.013627 | -0.018463 | 0.028135 | 0.027736 | 0.026517 | -0.016034 | 0.013398 | 0.011722 | 0.027426 | 0.007196 | 0.025812 | 43.667 | Yes |
| rs116843064 | 19 | 8429323 | A/G | 0.279099 | 0.038332 | 0.004085 | 0.082511 | -0.091282 | 0.076306 | 0.032293 | 0.037249 | -0.023625 | 0.079445 | -0.033126 | 0.073037 | 53.014 | Yes |
| rs429358 | 19 | 45411941 | C/T | -0.078043 | 0.014318 | 0.043644 | 0.029096 | -0.057728 | 0.027077 | 0.006996 | 0.014134 | 0.023033 | 0.028553 | -0.028260 | 0.026589 | 29.710 | No |
| rs7412 | 19 | 45412079 | T/C | 0.121307 | 0.018900 | -0.070293 | 0.039127 | -0.026686 | 0.036259 | 0.033712 | 0.018710 | -0.027234 | 0.038154 | -0.037803 | 0.035330 | 41.195 | Yes |
| rs35577563 | 19 | 45504349 | G/C | 0.056187 | 0.010854 | -0.025301 | 0.022143 | -0.000898 | 0.020600 | 0.008011 | 0.010735 | 0.034500 | 0.021755 | -0.044356 | 0.020145 | 26.797 | No |
| rs7679 | 20 | 44576502 | C/T | -0.078860 | 0.013247 | 0.018543 | 0.027105 | 0.000259 | 0.025388 | 0.000873 | 0.013178 | -0.004934 | 0.026652 | 0.010374 | 0.024959 | 35.439 | Yes |

**Table S413:** HDL cholesterol $\rightarrow$ Diastolic blood pressure (33 SNPs, 19 at the stricter selection threshold)

| | | | | Exposure | | | | | | Outcome | | | | | | | |
|---|---|---|---|---|---|---|---|---|---|---|---|---|---|---|---|---|---|
| SNP | Chr | Position (bp) | EA/OA | $\hat{\gamma}_o$ | SE | $\hat{\gamma}_f$ | SE | $\hat{\gamma}_m$ | SE | $\hat{\beta}_o$ | SE | $\hat{\beta}_f$ | SE | $\hat{\beta}_m$ | SE | $F$ | Strict |
| rs9433752 | 1 | 101718276 | A/G | -0.068013 | 0.013555 | 0.092002 | 0.027486 | 0.028284 | 0.025624 | 0.003940 | 0.012945 | -0.002913 | 0.026389 | -0.000718 | 0.024551 | 25.176 | No |
| rs4846914 | 1 | 230295691 | A/G | 0.066701 | 0.010624 | 0.022374 | 0.021342 | -0.021225 | 0.020248 | -0.007711 | 0.010128 | 0.004155 | 0.020449 | 0.011670 | 0.019313 | 39.417 | Yes |
| rs7557067 | 2 | 21208211 | G/A | 0.074588 | 0.012325 | -0.052716 | 0.025192 | 0.025477 | 0.023669 | -0.003329 | 0.011732 | 0.005111 | 0.024089 | 0.004667 | 0.022592 | 36.624 | Yes |
| rs57655227 | 2 | 33703788 | T/C | -0.064548 | 0.013489 | 0.052310 | 0.027339 | 0.066222 | 0.025205 | 0.015472 | 0.012832 | 0.014851 | 0.026102 | -0.047512 | 0.024113 | 22.898 | No |
| rs12620992 | 2 | 46556761 | C/G | -0.051972 | 0.010962 | 0.049252 | 0.022268 | 0.037127 | 0.020276 | 0.002632 | 0.010470 | -0.009213 | 0.021302 | -0.003570 | 0.019360 | 22.478 | No |
| rs4971849 | 2 | 49642745 | G/C | 0.060168 | 0.011835 | -0.049751 | 0.024148 | -0.067179 | 0.022128 | 0.001637 | 0.011297 | -0.002180 | 0.023169 | 0.004184 | 0.021171 | 25.846 | No |
| rs2943635 | 2 | 227077377 | T/C | -0.068758 | 0.011697 | 0.048662 | 0.023499 | -0.001577 | 0.021390 | 0.007913 | 0.011150 | -0.007269 | 0.022476 | 0.010694 | 0.020560 | 34.554 | Yes |
| rs4731702 | 7 | 130433384 | T/C | 0.051245 | 0.010444 | -0.050303 | 0.021134 | 0.017568 | 0.019580 | 0.000147 | 0.009934 | -0.037670 | 0.020239 | 0.008470 | 0.018755 | 24.075 | No |
| rs4240624 | 8 | 9184231 | A/G | 0.105360 | 0.018439 | -0.064099 | 0.036454 | 0.060976 | 0.033916 | 0.027078 | 0.017481 | -0.083954 | 0.034868 | 0.000089 | 0.032381 | 32.650 | Yes |
| rs1801177 | 8 | 19805708 | A/G | -0.256929 | 0.038484 | 0.103647 | 0.078649 | -0.006103 | 0.070856 | 0.078372 | 0.036527 | -0.112515 | 0.074103 | -0.039735 | 0.066980 | 44.572 | Yes |
| rs13702 | 8 | 19824492 | C/T | 0.132776 | 0.011593 | -0.035480 | 0.023366 | 0.033538 | 0.022001 | -0.002963 | 0.011020 | 0.000729 | 0.022322 | -0.003355 | 0.020985 | 131.174 | Yes |
| rs72691630 | 8 | 144297787 | A/G | 0.069190 | 0.013658 | -0.065667 | 0.027853 | 0.006801 | 0.025859 | -0.008146 | 0.013043 | 0.023850 | 0.026611 | -0.005735 | 0.024618 | 25.663 | No |
| rs7024300 | 9 | 107589567 | T/C | 0.146815 | 0.030774 | 0.000041 | 0.063162 | -0.067286 | 0.060584 | -0.004470 | 0.029545 | -0.026357 | 0.059936 | 0.002281 | 0.056689 | 22.760 | No |
| rs3890182 | 9 | 107647655 | A/G | -0.099222 | 0.015690 | -0.015779 | 0.032053 | 0.048271 | 0.029791 | 0.008265 | 0.014970 | 0.020227 | 0.030773 | -0.030420 | 0.028555 | 39.992 | Yes |
| rs2692825 | 10 | 7254272 | A/G | 0.054902 | 0.011104 | -0.082733 | 0.022384 | -0.013632 | 0.020269 | 0.005542 | 0.010557 | 0.014050 | 0.021469 | -0.016729 | 0.019481 | 24.447 | No |
| rs10838687 | 11 | 47312892 | G/T | 0.062381 | 0.012892 | -0.023862 | 0.026340 | 0.001631 | 0.024374 | -0.009054 | 0.012288 | -0.008697 | 0.024990 | -0.014572 | 0.023147 | 23.413 | No |
| rs174535 | 11 | 61551356 | C/T | -0.067173 | 0.010906 | -0.004843 | 0.021940 | 0.010972 | 0.020412 | 0.007930 | 0.010392 | -0.004214 | 0.021034 | 0.001677 | 0.019553 | 37.937 | Yes |
| rs964184 | 11 | 116648917 | C/G | 0.107617 | 0.015283 | 0.024227 | 0.030779 | -0.003468 | 0.028778 | -0.016649 | 0.014555 | 0.029645 | 0.029534 | -0.008618 | 0.027591 | 49.584 | Yes |
| rs10773112 | 12 | 125338529 | T/C | 0.061032 | 0.011552 | -0.014909 | 0.023111 | -0.028098 | 0.021347 | 0.003917 | 0.011006 | 0.022479 | 0.022075 | -0.030353 | 0.020441 | 27.913 | No |
| rs35853021 | 15 | 58680643 | T/G | 0.109185 | 0.010785 | -0.031972 | 0.022055 | 0.046431 | 0.020785 | 0.014853 | 0.010295 | -0.005554 | 0.021021 | -0.023967 | 0.019769 | 102.491 | Yes |
| rs1800588 | 15 | 58723675 | T/C | 0.133179 | 0.012547 | 0.006470 | 0.025863 | -0.004677 | 0.024160 | -0.023549 | 0.011970 | 0.027105 | 0.024631 | 0.016888 | 0.023052 | 112.666 | Yes |
| rs62015780 | 16 | 6079213 | G/A | -0.095865 | 0.019617 | 0.128257 | 0.038823 | 0.046608 | 0.036670 | 0.000029 | 0.018658 | 0.014821 | 0.037403 | -0.017801 | 0.035332 | 23.881 | No |
| rs3764261 | 16 | 56993324 | A/C | 0.252993 | 0.011114 | 0.014434 | 0.022594 | -0.006773 | 0.021160 | -0.021489 | 0.010576 | 0.019899 | 0.021583 | 0.014211 | 0.020174 | 518.175 | Yes |
| rs5880 | 16 | 57015091 | C/G | -0.302936 | 0.022508 | 0.007362 | 0.045371 | 0.015937 | 0.042271 | 0.008909 | 0.021393 | 0.015691 | 0.043695 | -0.029875 | 0.040716 | 181.146 | Yes |
| rs255053 | 16 | 68020492 | A/G | 0.072556 | 0.013784 | -0.026841 | 0.027831 | -0.020397 | 0.025567 | 0.019097 | 0.013119 | 0.003466 | 0.026486 | -0.031556 | 0.024361 | 27.707 | No |
| rs72836561 | 17 | 41926126 | T/C | -0.201481 | 0.030400 | -0.017654 | 0.059675 | 0.044747 | 0.055711 | 0.008381 | 0.028542 | -0.032930 | 0.057041 | 0.008150 | 0.053597 | 43.926 | Yes |
| rs77960347 | 18 | 47109955 | G/A | 0.348165 | 0.046292 | -0.077525 | 0.096937 | 0.008900 | 0.089154 | -0.056321 | 0.044061 | 0.097245 | 0.090965 | 0.029401 | 0.083900 | 56.566 | Yes |
| rs2156552 | 18 | 47181668 | T/A | 0.090049 | 0.013627 | -0.018463 | 0.028135 | 0.027736 | 0.026517 | -0.011513 | 0.012978 | 0.042031 | 0.026846 | -0.012671 | 0.025306 | 43.667 | Yes |
| rs116843064 | 19 | 8429323 | A/G | 0.279099 | 0.038332 | 0.004085 | 0.082511 | -0.091282 | 0.076306 | -0.001887 | 0.036112 | -0.057624 | 0.077730 | 0.039877 | 0.071653 | 53.014 | Yes |
| rs429358 | 19 | 45411941 | C/T | -0.078043 | 0.014318 | 0.043644 | 0.029096 | -0.057728 | 0.027077 | 0.008557 | 0.013654 | -0.045127 | 0.027871 | 0.008695 | 0.025975 | 29.710 | No |
| rs7412 | 19 | 45412079 | T/C | 0.121307 | 0.018900 | -0.070293 | 0.039127 | -0.026686 | 0.036259 | -0.020844 | 0.017995 | 0.048009 | 0.037178 | -0.006564 | 0.034606 | 41.195 | Yes |
| rs35577563 | 19 | 45504349 | G/C | 0.056187 | 0.010854 | -0.025301 | 0.022143 | -0.000898 | 0.020600 | 0.001274 | 0.010350 | -0.014455 | 0.021148 | 0.021731 | 0.019636 | 26.797 | No |
| rs7679 | 20 | 44576502 | C/T | -0.078860 | 0.013247 | 0.018543 | 0.027105 | 0.000259 | 0.025388 | 0.019886 | 0.012685 | -0.014846 | 0.026004 | -0.024198 | 0.024366 | 35.439 | Yes |

**Table S414:** HDL cholesterol $\rightarrow$ Drinks per week (33 SNPs, 19 at the stricter selection threshold)

| | | | | Exposure | | | | | | Outcome | | | | | | | |
|---|---|---|---|---|---|---|---|---|---|---|---|---|---|---|---|---|---|
| SNP | Chr | Position (bp) | EA/OA | $\hat{\gamma}_o$ | SE | $\hat{\gamma}_f$ | SE | $\hat{\gamma}_m$ | SE | $\hat{\beta}_o$ | SE | $\hat{\beta}_f$ | SE | $\hat{\beta}_m$ | SE | $F$ | Strict |
| rs9433752 | 1 | 101718276 | A/G | -0.068013 | 0.013555 | 0.092002 | 0.027486 | 0.028284 | 0.025624 | 0.005136 | 0.022844 | 0.037031 | 0.045752 | -0.038441 | 0.042252 | 25.176 | No |
| rs4846914 | 1 | 230295691 | A/G | 0.066701 | 0.010624 | 0.022374 | 0.021342 | -0.021225 | 0.020248 | 0.011857 | 0.017852 | 0.019010 | 0.035982 | -0.032511 | 0.033751 | 39.417 | Yes |
| rs7557067 | 2 | 21208211 | G/A | 0.074588 | 0.012325 | -0.052716 | 0.025192 | 0.025477 | 0.023669 | 0.004416 | 0.020509 | -0.062010 | 0.042072 | 0.064378 | 0.039671 | 36.624 | Yes |
| rs57655227 | 2 | 33703788 | T/C | -0.064548 | 0.013489 | 0.052310 | 0.027339 | 0.066222 | 0.025205 | 0.004120 | 0.022571 | -0.005307 | 0.045467 | 0.001469 | 0.042022 | 22.898 | No |
| rs12620992 | 2 | 46556761 | C/G | -0.051972 | 0.010962 | 0.049252 | 0.022268 | 0.037127 | 0.020276 | -0.009266 | 0.018703 | 0.020438 | 0.037737 | 0.009683 | 0.034286 | 22.478 | No |
| rs4971849 | 2 | 49642745 | G/C | 0.060168 | 0.011835 | -0.049751 | 0.024148 | -0.067179 | 0.022128 | 0.030711 | 0.019752 | -0.049383 | 0.040778 | 0.004176 | 0.037249 | 25.846 | No |
| rs2943635 | 2 | 227077377 | T/C | -0.068758 | 0.011697 | 0.048662 | 0.023499 | -0.001577 | 0.021390 | -0.012792 | 0.019552 | -0.030464 | 0.038725 | 0.033210 | 0.035289 | 34.554 | Yes |
| rs4731702 | 7 | 130433384 | T/C | 0.051245 | 0.010444 | -0.050303 | 0.021134 | 0.017568 | 0.019580 | -0.006959 | 0.017517 | 0.036277 | 0.035677 | -0.027185 | 0.033009 | 24.075 | No |
| rs4240624 | 8 | 9184231 | A/G | 0.105360 | 0.018439 | -0.064099 | 0.036454 | 0.060976 | 0.033916 | 0.023994 | 0.030629 | 0.053302 | 0.060712 | -0.055999 | 0.056135 | 32.650 | Yes |
| rs1801177 | 8 | 19805708 | A/G | -0.256929 | 0.038484 | 0.103647 | 0.078649 | -0.006103 | 0.070856 | 0.132213 | 0.062594 | -0.137582 | 0.122504 | -0.091643 | 0.107748 | 44.572 | Yes |
| rs13702 | 8 | 19824492 | C/T | 0.132776 | 0.011593 | -0.035480 | 0.023366 | 0.033538 | 0.022001 | 0.033105 | 0.019565 | -0.038536 | 0.038827 | -0.026045 | 0.036311 | 131.174 | Yes |
| rs72691630 | 8 | 144297787 | A/G | 0.069190 | 0.013658 | -0.065667 | 0.027853 | 0.006801 | 0.025859 | 0.003629 | 0.022965 | -0.041251 | 0.046187 | 0.019481 | 0.042669 | 25.663 | No |
| rs7024300 | 9 | 107589567 | T/C | 0.146815 | 0.030774 | 0.000041 | 0.063162 | -0.067286 | 0.060584 | -0.017040 | 0.050474 | -0.079364 | 0.100583 | 0.085238 | 0.094522 | 22.760 | No |
| rs3890182 | 9 | 107647655 | A/G | -0.099222 | 0.015690 | -0.015779 | 0.032053 | 0.048271 | 0.029791 | 0.002655 | 0.026460 | 0.033137 | 0.054579 | -0.037716 | 0.050519 | 39.992 | Yes |
| rs2692825 | 10 | 7254272 | A/G | 0.054902 | 0.011104 | -0.082733 | 0.022384 | -0.013632 | 0.020269 | 0.021874 | 0.018770 | -0.053037 | 0.037150 | 0.007011 | 0.033999 | 24.447 | No |
| rs10838687 | 11 | 47312892 | G/T | 0.062381 | 0.012892 | -0.023862 | 0.026340 | 0.001631 | 0.024374 | 0.047510 | 0.021529 | -0.028229 | 0.043794 | -0.075408 | 0.040320 | 23.413 | No |
| rs174535 | 11 | 61551356 | C/T | -0.067173 | 0.010906 | -0.004843 | 0.021940 | 0.010972 | 0.020412 | -0.034047 | 0.018496 | 0.047517 | 0.036494 | 0.007494 | 0.033962 | 37.937 | Yes |
| rs964184 | 11 | 116648917 | C/G | 0.107617 | 0.015283 | 0.024227 | 0.030779 | -0.003468 | 0.028778 | 0.004559 | 0.025909 | 0.021015 | 0.051672 | -0.032795 | 0.047987 | 49.584 | Yes |
| rs10773112 | 12 | 125338529 | T/C | 0.061032 | 0.011552 | -0.014909 | 0.023111 | -0.028098 | 0.021347 | -0.004057 | 0.019167 | -0.038085 | 0.039201 | 0.034689 | 0.035961 | 27.913 | No |
| rs35853021 | 15 | 58680643 | T/G | 0.109185 | 0.010785 | -0.031972 | 0.022055 | 0.046431 | 0.020785 | -0.047124 | 0.018063 | 0.071638 | 0.036812 | 0.025344 | 0.034789 | 102.491 | Yes |
| rs1800588 | 15 | 58723675 | T/C | 0.133179 | 0.012547 | 0.006470 | 0.025863 | -0.004677 | 0.024160 | -0.012840 | 0.020886 | -0.008968 | 0.042613 | 0.029355 | 0.040316 | 112.666 | Yes |
| rs62015780 | 16 | 6079213 | G/A | -0.095865 | 0.019617 | 0.128257 | 0.038823 | 0.046608 | 0.036670 | 0.035696 | 0.032451 | -0.116274 | 0.064086 | 0.045893 | 0.061558 | 23.881 | No |
| rs3764261 | 16 | 56993324 | A/C | 0.252993 | 0.011114 | 0.014434 | 0.022594 | -0.006773 | 0.021160 | -0.014435 | 0.018630 | -0.007970 | 0.037506 | 0.036554 | 0.035321 | 518.175 | Yes |
| rs5880 | 16 | 57015091 | C/G | -0.302936 | 0.022508 | 0.007362 | 0.045371 | 0.015937 | 0.042271 | -0.044624 | 0.037389 | 0.115975 | 0.080317 | -0.018799 | 0.075362 | 181.146 | Yes |
| rs255053 | 16 | 68020492 | A/G | 0.072556 | 0.013784 | -0.026841 | 0.027831 | -0.020397 | 0.025567 | 0.017216 | 0.023204 | -0.037150 | 0.046467 | -0.010230 | 0.043031 | 27.707 | No |
| rs72836561 | 17 | 41926126 | T/C | -0.201481 | 0.030400 | -0.017654 | 0.059675 | 0.044747 | 0.055711 | -0.006875 | 0.049309 | 0.021175 | 0.101713 | 0.020556 | 0.095553 | 43.926 | Yes |
| rs77960347 | 18 | 47109955 | G/A | 0.348165 | 0.046292 | -0.077525 | 0.096937 | 0.008900 | 0.089154 | -0.147202 | 0.077345 | 0.258273 | 0.158724 | 0.049908 | 0.148034 | 56.566 | Yes |
| rs2156552 | 18 | 47181668 | T/A | 0.090049 | 0.013627 | -0.018463 | 0.028135 | 0.027736 | 0.026517 | -0.014802 | 0.022779 | 0.028653 | 0.046808 | 0.000178 | 0.043805 | 43.667 | Yes |
| rs116843064 | 19 | 8429323 | A/G | 0.279099 | 0.038332 | 0.004085 | 0.082511 | -0.091282 | 0.076306 | 0.032169 | 0.063321 | -0.052257 | 0.131540 | 0.015943 | 0.121589 | 53.014 | Yes |
| rs429358 | 19 | 45411941 | C/T | -0.078043 | 0.014318 | 0.043644 | 0.029096 | -0.057728 | 0.027077 | -0.040378 | 0.023802 | 0.018841 | 0.049059 | 0.041341 | 0.045283 | 29.710 | No |
| rs7412 | 19 | 45412079 | T/C | 0.121307 | 0.018900 | -0.070293 | 0.039127 | -0.026686 | 0.036259 | 0.016012 | 0.031536 | -0.097622 | 0.063233 | 0.048951 | 0.059075 | 41.195 | Yes |
| rs35577563 | 19 | 45504349 | G/C | 0.056187 | 0.010854 | -0.025301 | 0.022143 | -0.000898 | 0.020600 | -0.017142 | 0.018245 | 0.052108 | 0.037165 | -0.021899 | 0.034368 | 26.797 | No |
| rs7679 | 20 | 44576502 | C/T | -0.078860 | 0.013247 | 0.018543 | 0.027105 | 0.000259 | 0.025388 | 0.012374 | 0.022614 | -0.015901 | 0.045428 | 0.002428 | 0.042365 | 35.439 | Yes |

**Table S415:** HDL cholesterol $\rightarrow$ Eczema (33 SNPs, 19 at the stricter selection threshold)

| | | | | Exposure | | | | | | Outcome | | | | | | | |
|---|---|---|---|---|---|---|---|---|---|---|---|---|---|---|---|---|---|
| SNP | Chr | Position (bp) | EA/OA | $\hat{\gamma}_o$ | SE | $\hat{\gamma}_f$ | SE | $\hat{\gamma}_m$ | SE | $\hat{\beta}_o$ | SE | $\hat{\beta}_f$ | SE | $\hat{\beta}_m$ | SE | $F$ | Strict |
| rs9433752 | 1 | 101718276 | A/G | -0.068013 | 0.013555 | 0.092002 | 0.027486 | 0.028284 | 0.025624 | -0.003799 | 0.002393 | 0.002515 | 0.004830 | 0.006062 | 0.004484 | 25.176 | No |
| rs4846914 | 1 | 230295691 | A/G | 0.066701 | 0.010624 | 0.022374 | 0.021342 | -0.021225 | 0.020248 | -0.001152 | 0.001871 | 0.001904 | 0.003739 | -0.000460 | 0.003522 | 39.417 | Yes |
| rs7557067 | 2 | 21208211 | G/A | 0.074588 | 0.012325 | -0.052716 | 0.025192 | 0.025477 | 0.023669 | -0.001357 | 0.002174 | -0.003547 | 0.004419 | 0.007467 | 0.004123 | 36.624 | Yes |
| rs57655227 | 2 | 33703788 | T/C | -0.064548 | 0.013489 | 0.052310 | 0.027339 | 0.066222 | 0.025205 | -0.001546 | 0.002366 | -0.000764 | 0.004778 | 0.003578 | 0.004407 | 22.898 | No |
| rs12620992 | 2 | 46556761 | C/G | -0.051972 | 0.010962 | 0.049252 | 0.022268 | 0.037127 | 0.020276 | -0.001762 | 0.001956 | -0.005059 | 0.003911 | 0.008827 | 0.003536 | 22.478 | No |
| rs4971849 | 2 | 49642745 | G/C | 0.060168 | 0.011835 | -0.049751 | 0.024148 | -0.067179 | 0.022128 | -0.002598 | 0.002099 | 0.008694 | 0.004236 | -0.002722 | 0.003856 | 25.846 | No |
| rs2943635 | 2 | 227077377 | T/C | -0.068758 | 0.011697 | 0.048662 | 0.023499 | -0.001577 | 0.021390 | -0.000808 | 0.002081 | -0.001239 | 0.004116 | 0.003003 | 0.003749 | 34.554 | Yes |
| rs4731702 | 7 | 130433384 | T/C | 0.051245 | 0.010444 | -0.050303 | 0.021134 | 0.017568 | 0.019580 | -0.002485 | 0.001842 | 0.000665 | 0.003701 | 0.004019 | 0.003422 | 24.075 | No |
| rs4240624 | 8 | 9184231 | A/G | 0.105360 | 0.018439 | -0.064099 | 0.036454 | 0.060976 | 0.033916 | 0.002761 | 0.003252 | 0.000016 | 0.006450 | -0.006377 | 0.005965 | 32.650 | Yes |
| rs1801177 | 8 | 19805708 | A/G | -0.256929 | 0.038484 | 0.103647 | 0.078649 | -0.006103 | 0.070856 | -0.003595 | 0.006846 | 0.014949 | 0.013734 | -0.010831 | 0.012192 | 44.572 | Yes |
| rs13702 | 8 | 19824492 | C/T | 0.132776 | 0.011593 | -0.035480 | 0.023366 | 0.033538 | 0.022001 | 0.000064 | 0.002040 | -0.001340 | 0.004085 | 0.001558 | 0.003834 | 131.174 | Yes |
| rs72691630 | 8 | 144297787 | A/G | 0.069190 | 0.013658 | -0.065667 | 0.027853 | 0.006801 | 0.025859 | 0.000290 | 0.002427 | 0.003542 | 0.004890 | -0.003078 | 0.004488 | 25.663 | No |
| rs7024300 | 9 | 107589567 | T/C | 0.146815 | 0.030774 | 0.000041 | 0.063162 | -0.067286 | 0.060584 | 0.002340 | 0.005466 | -0.038413 | 0.010973 | 0.033784 | 0.010297 | 22.760 | No |
| rs3890182 | 9 | 107647655 | A/G | -0.099222 | 0.015690 | -0.015779 | 0.032053 | 0.048271 | 0.029791 | 0.001070 | 0.002772 | -0.001250 | 0.005662 | -0.003908 | 0.005217 | 39.992 | Yes |
| rs2692825 | 10 | 7254272 | A/G | 0.054902 | 0.011104 | -0.082733 | 0.022384 | -0.013632 | 0.020269 | 0.000026 | 0.001967 | 0.000904 | 0.003936 | 0.000036 | 0.003561 | 24.447 | No |
| rs10838687 | 11 | 47312892 | G/T | 0.062381 | 0.012892 | -0.023862 | 0.026340 | 0.001631 | 0.024374 | 0.002155 | 0.002274 | -0.008393 | 0.004597 | 0.001659 | 0.004245 | 23.413 | No |
| rs174535 | 11 | 61551356 | C/T | -0.067173 | 0.010906 | -0.004843 | 0.021940 | 0.010972 | 0.020412 | -0.002585 | 0.001920 | 0.004429 | 0.003854 | 0.001245 | 0.003569 | 37.937 | Yes |
| rs964184 | 11 | 116648917 | C/G | 0.107617 | 0.015283 | 0.024227 | 0.030779 | -0.003468 | 0.028778 | 0.000590 | 0.002693 | 0.002844 | 0.005424 | -0.000577 | 0.005038 | 49.584 | Yes |
| rs10773112 | 12 | 125338529 | T/C | 0.061032 | 0.011552 | -0.014909 | 0.023111 | -0.028098 | 0.021347 | -0.002912 | 0.002034 | 0.001645 | 0.004033 | 0.002178 | 0.003732 | 27.913 | No |
| rs35853021 | 15 | 58680643 | T/G | 0.109185 | 0.010785 | -0.031972 | 0.022055 | 0.046431 | 0.020785 | 0.002574 | 0.001902 | -0.004481 | 0.003846 | 0.000266 | 0.003609 | 102.491 | Yes |
| rs1800588 | 15 | 58723675 | T/C | 0.133179 | 0.012547 | 0.006470 | 0.025863 | -0.004677 | 0.024160 | -0.001650 | 0.002214 | -0.001500 | 0.004522 | 0.004331 | 0.004228 | 112.666 | Yes |
| rs62015780 | 16 | 6079213 | G/A | -0.095865 | 0.019617 | 0.128257 | 0.038823 | 0.046608 | 0.036670 | -0.001302 | 0.003459 | -0.000844 | 0.006865 | 0.000125 | 0.006463 | 23.881 | No |
| rs3764261 | 16 | 56993324 | A/C | 0.252993 | 0.011114 | 0.014434 | 0.022594 | -0.006773 | 0.021160 | 0.000685 | 0.001956 | -0.003663 | 0.003959 | 0.002563 | 0.003680 | 518.175 | Yes |
| rs5880 | 16 | 57015091 | C/G | -0.302936 | 0.022508 | 0.007362 | 0.045371 | 0.015937 | 0.042271 | -0.000767 | 0.003949 | -0.001162 | 0.007964 | 0.000119 | 0.007361 | 181.146 | Yes |
| rs255053 | 16 | 68020492 | A/G | 0.072556 | 0.013784 | -0.026841 | 0.027831 | -0.020397 | 0.025567 | 0.003377 | 0.002442 | -0.002497 | 0.004885 | -0.004743 | 0.004485 | 27.707 | No |
| rs72836561 | 17 | 41926126 | T/C | -0.201481 | 0.030400 | -0.017654 | 0.059675 | 0.044747 | 0.055711 | 0.006493 | 0.005285 | -0.017056 | 0.010433 | 0.003850 | 0.009832 | 43.926 | Yes |
| rs77960347 | 18 | 47109955 | G/A | 0.348165 | 0.046292 | -0.077525 | 0.096937 | 0.008900 | 0.089154 | 0.008039 | 0.008101 | -0.016229 | 0.016484 | 0.005586 | 0.015272 | 56.566 | Yes |
| rs2156552 | 18 | 47181668 | T/A | 0.090049 | 0.013627 | -0.018463 | 0.028135 | 0.027736 | 0.026517 | -0.000215 | 0.002398 | -0.000049 | 0.004922 | 0.000112 | 0.004626 | 43.667 | Yes |
| rs116843064 | 19 | 8429323 | A/G | 0.279099 | 0.038332 | 0.004085 | 0.082511 | -0.091282 | 0.076306 | -0.013391 | 0.006721 | 0.023130 | 0.014333 | 0.002035 | 0.013274 | 53.014 | Yes |
| rs429358 | 19 | 45411941 | C/T | -0.078043 | 0.014318 | 0.043644 | 0.029096 | -0.057728 | 0.027077 | 0.001060 | 0.002526 | -0.000896 | 0.005114 | -0.002746 | 0.004735 | 29.710 | No |
| rs7412 | 19 | 45412079 | T/C | 0.121307 | 0.018900 | -0.070293 | 0.039127 | -0.026686 | 0.036259 | 0.001280 | 0.003338 | -0.003149 | 0.006884 | 0.002881 | 0.006348 | 41.195 | Yes |
| rs35577563 | 19 | 45504349 | G/C | 0.056187 | 0.010854 | -0.025301 | 0.022143 | -0.000898 | 0.020600 | -0.000928 | 0.001917 | 0.005091 | 0.003873 | -0.004719 | 0.003587 | 26.797 | No |
| rs7679 | 20 | 44576502 | C/T | -0.078860 | 0.013247 | 0.018543 | 0.027105 | 0.000259 | 0.025388 | -0.002082 | 0.002354 | 0.002730 | 0.004785 | 0.002031 | 0.004464 | 35.439 | Yes |

**Table S416:** HDL cholesterol $\rightarrow$ Educational attainment (33 SNPs, 19 at the stricter selection threshold)

| | | | | Exposure | | | | | | Outcome | | | | | | | |
|---|---|---|---|---|---|---|---|---|---|---|---|---|---|---|---|---|---|
| SNP | Chr | Position (bp) | EA/OA | $\hat{\gamma}_o$ | SE | $\hat{\gamma}_f$ | SE | $\hat{\gamma}_m$ | SE | $\hat{\beta}_o$ | SE | $\hat{\beta}_f$ | SE | $\hat{\beta}_m$ | SE | $F$ | Strict |
| rs9433752 | 1 | 101718276 | A/G | -0.068013 | 0.013555 | 0.092002 | 0.027486 | 0.028284 | 0.025624 | -0.015691 | 0.011899 | 0.007845 | 0.023880 | 0.027300 | 0.022238 | 25.176 | No |
| rs4846914 | 1 | 230295691 | A/G | 0.066701 | 0.010624 | 0.022374 | 0.021342 | -0.021225 | 0.020248 | 0.023740 | 0.009296 | -0.017434 | 0.018476 | -0.022264 | 0.017480 | 39.417 | Yes |
| rs7557067 | 2 | 21208211 | G/A | 0.074588 | 0.012325 | -0.052716 | 0.025192 | 0.025477 | 0.023669 | 0.003438 | 0.010781 | -0.009175 | 0.021776 | 0.001370 | 0.020445 | 36.624 | Yes |
| rs57655227 | 2 | 33703788 | T/C | -0.064548 | 0.013489 | 0.052310 | 0.027339 | 0.066222 | 0.025205 | 0.013021 | 0.011802 | -0.015343 | 0.023616 | -0.005744 | 0.021850 | 22.898 | No |
| rs12620992 | 2 | 46556761 | C/G | -0.051972 | 0.010962 | 0.049252 | 0.022268 | 0.037127 | 0.020276 | 0.011853 | 0.009521 | 0.033487 | 0.019164 | -0.052975 | 0.017474 | 22.478 | No |
| rs4971849 | 2 | 49642745 | G/C | 0.060168 | 0.011835 | -0.049751 | 0.024148 | -0.067179 | 0.022128 | -0.004741 | 0.010301 | 0.017908 | 0.020914 | -0.004427 | 0.019156 | 25.846 | No |
| rs2943635 | 2 | 227077377 | T/C | -0.068758 | 0.011697 | 0.048662 | 0.023499 | -0.001577 | 0.021390 | 0.010309 | 0.010156 | -0.024908 | 0.020228 | 0.005412 | 0.018574 | 34.554 | Yes |
| rs4731702 | 7 | 130433384 | T/C | 0.051245 | 0.010444 | -0.050303 | 0.021134 | 0.017568 | 0.019580 | -0.008803 | 0.009137 | 0.025459 | 0.018322 | -0.009870 | 0.017018 | 24.075 | No |
| rs4240624 | 8 | 9184231 | A/G | 0.105360 | 0.018439 | -0.064099 | 0.036454 | 0.060976 | 0.033916 | -0.018264 | 0.016044 | 0.039040 | 0.031606 | -0.005491 | 0.029385 | 32.650 | Yes |
| rs1801177 | 8 | 19805708 | A/G | -0.256929 | 0.038484 | 0.103647 | 0.078649 | -0.006103 | 0.070856 | 0.044877 | 0.033579 | -0.179336 | 0.067180 | 0.071218 | 0.060630 | 44.572 | Yes |
| rs13702 | 8 | 19824492 | C/T | 0.132776 | 0.011593 | -0.035480 | 0.023366 | 0.033538 | 0.022001 | -0.014239 | 0.010144 | 0.033427 | 0.020194 | 0.010163 | 0.019027 | 131.174 | Yes |
| rs72691630 | 8 | 144297787 | A/G | 0.069190 | 0.013658 | -0.065667 | 0.027853 | 0.006801 | 0.025859 | -0.015056 | 0.011918 | -0.030938 | 0.024025 | 0.055263 | 0.022289 | 25.663 | No |
| rs7024300 | 9 | 107589567 | T/C | 0.146815 | 0.030774 | 0.000041 | 0.063162 | -0.067286 | 0.060584 | -0.005816 | 0.027115 | 0.005590 | 0.054307 | 0.027781 | 0.051311 | 22.760 | No |
| rs3890182 | 9 | 107647655 | A/G | -0.099222 | 0.015690 | -0.015779 | 0.032053 | 0.048271 | 0.029791 | 0.006728 | 0.013749 | -0.007798 | 0.027852 | -0.006370 | 0.025894 | 39.992 | Yes |
| rs2692825 | 10 | 7254272 | A/G | 0.054902 | 0.011104 | -0.082733 | 0.022384 | -0.013632 | 0.020269 | -0.001453 | 0.009600 | 0.006245 | 0.019347 | -0.004933 | 0.017626 | 24.447 | No |
| rs10838687 | 11 | 47312892 | G/T | 0.062381 | 0.012892 | -0.023862 | 0.026340 | 0.001631 | 0.024374 | -0.001752 | 0.011300 | -0.007132 | 0.022621 | 0.015000 | 0.020969 | 23.413 | No |
| rs174535 | 11 | 61551356 | C/T | -0.067173 | 0.010906 | -0.004843 | 0.021940 | 0.010972 | 0.020412 | 0.012808 | 0.009556 | -0.050159 | 0.019062 | 0.026335 | 0.017740 | 37.937 | Yes |
| rs964184 | 11 | 116648917 | C/G | 0.107617 | 0.015283 | 0.024227 | 0.030779 | -0.003468 | 0.028778 | 0.000897 | 0.013399 | -0.024243 | 0.026756 | 0.019605 | 0.025008 | 49.584 | Yes |
| rs10773112 | 12 | 125338529 | T/C | 0.061032 | 0.011552 | -0.014909 | 0.023111 | -0.028098 | 0.021347 | 0.006350 | 0.010121 | 0.009884 | 0.019967 | -0.019971 | 0.018523 | 27.913 | No |
| rs35853021 | 15 | 58680643 | T/G | 0.109185 | 0.010785 | -0.031972 | 0.022055 | 0.046431 | 0.020785 | -0.007146 | 0.009464 | 0.005170 | 0.018986 | 0.009175 | 0.017898 | 102.491 | Yes |
| rs1800588 | 15 | 58723675 | T/C | 0.133179 | 0.012547 | 0.006470 | 0.025863 | -0.004677 | 0.024160 | -0.006485 | 0.011014 | 0.007227 | 0.022339 | 0.007986 | 0.020947 | 112.666 | Yes |
| rs62015780 | 16 | 6079213 | G/A | -0.095865 | 0.019617 | 0.128257 | 0.038823 | 0.046608 | 0.036670 | -0.026373 | 0.017110 | 0.008954 | 0.033759 | 0.038619 | 0.032008 | 23.881 | No |
| rs3764261 | 16 | 56993324 | A/C | 0.252993 | 0.011114 | 0.014434 | 0.022594 | -0.006773 | 0.021160 | 0.007530 | 0.009714 | -0.003088 | 0.019523 | -0.010026 | 0.018286 | 518.175 | Yes |
| rs5880 | 16 | 57015091 | C/G | -0.302936 | 0.022508 | 0.007362 | 0.045371 | 0.015937 | 0.042271 | 0.033238 | 0.019639 | -0.036440 | 0.039453 | -0.020327 | 0.036847 | 181.146 | Yes |
| rs255053 | 16 | 68020492 | A/G | 0.072556 | 0.013784 | -0.026841 | 0.027831 | -0.020397 | 0.025567 | -0.014686 | 0.011996 | -0.018953 | 0.023948 | 0.024004 | 0.022098 | 27.707 | No |
| rs72836561 | 17 | 41926126 | T/C | -0.201481 | 0.030400 | -0.017654 | 0.059675 | 0.044747 | 0.055711 | -0.001038 | 0.026298 | 0.020082 | 0.051836 | -0.004176 | 0.048810 | 43.926 | Yes |
| rs77960347 | 18 | 47109955 | G/A | 0.348165 | 0.046292 | -0.077525 | 0.096937 | 0.008900 | 0.089154 | -0.020068 | 0.040603 | -0.033607 | 0.082814 | 0.051806 | 0.075933 | 56.566 | Yes |
| rs2156552 | 18 | 47181668 | T/A | 0.090049 | 0.013627 | -0.018463 | 0.028135 | 0.027736 | 0.026517 | 0.024212 | 0.011937 | -0.017913 | 0.024331 | -0.028195 | 0.022990 | 43.667 | Yes |
| rs116843064 | 19 | 8429323 | A/G | 0.279099 | 0.038332 | 0.004085 | 0.082511 | -0.091282 | 0.076306 | -0.012737 | 0.033318 | 0.049814 | 0.070644 | 0.031836 | 0.065088 | 53.014 | Yes |
| rs429358 | 19 | 45411941 | C/T | -0.078043 | 0.014318 | 0.043644 | 0.029096 | -0.057728 | 0.027077 | 0.011563 | 0.012560 | -0.004682 | 0.025243 | -0.012460 | 0.023577 | 29.710 | No |
| rs7412 | 19 | 45412079 | T/C | 0.121307 | 0.018900 | -0.070293 | 0.039127 | -0.026686 | 0.036259 | 0.009191 | 0.016550 | -0.023301 | 0.033644 | -0.011196 | 0.031301 | 41.195 | Yes |
| rs35577563 | 19 | 45504349 | G/C | 0.056187 | 0.010854 | -0.025301 | 0.022143 | -0.000898 | 0.020600 | -0.000648 | 0.009491 | 0.002068 | 0.019118 | -0.004688 | 0.017758 | 26.797 | No |
| rs7679 | 20 | 44576502 | C/T | -0.078860 | 0.013247 | 0.018543 | 0.027105 | 0.000259 | 0.025388 | 0.001422 | 0.011653 | 0.032229 | 0.023485 | -0.045671 | 0.022055 | 35.439 | Yes |

**Table S417:** HDL cholesterol $\rightarrow$ Ever smoked (33 SNPs, 19 at the stricter selection threshold)

| | | | | Exposure | | | | | | Outcome | | | | | | | |
|---|---|---|---|---|---|---|---|---|---|---|---|---|---|---|---|---|---|
| SNP | Chr | Position (bp) | EA/OA | $\hat{\gamma}_o$ | SE | $\hat{\gamma}_f$ | SE | $\hat{\gamma}_m$ | SE | $\hat{\beta}_o$ | SE | $\hat{\beta}_f$ | SE | $\hat{\beta}_m$ | SE | $F$ | Strict |
| rs9433752 | 1 | 101718276 | A/G | -0.068013 | 0.013555 | 0.092002 | 0.027486 | 0.028284 | 0.025624 | -0.000084 | 0.006362 | -0.007701 | 0.012976 | 0.001719 | 0.012059 | 25.176 | No |
| rs4846914 | 1 | 230295691 | A/G | 0.066701 | 0.010624 | 0.022374 | 0.021342 | -0.021225 | 0.020248 | 0.001986 | 0.004979 | -0.007050 | 0.010061 | 0.003677 | 0.009490 | 39.417 | Yes |
| rs7557067 | 2 | 21208211 | G/A | 0.074588 | 0.012325 | -0.052716 | 0.025192 | 0.025477 | 0.023669 | 0.001268 | 0.005766 | 0.007738 | 0.011815 | -0.004299 | 0.011068 | 36.624 | Yes |
| rs57655227 | 2 | 33703788 | T/C | -0.064548 | 0.013489 | 0.052310 | 0.027339 | 0.066222 | 0.025205 | 0.003801 | 0.006304 | -0.018319 | 0.012833 | 0.011417 | 0.011850 | 22.898 | No |
| rs12620992 | 2 | 46556761 | C/G | -0.051972 | 0.010962 | 0.049252 | 0.022268 | 0.037127 | 0.020276 | -0.005097 | 0.005156 | 0.005417 | 0.010480 | 0.005882 | 0.009515 | 22.478 | No |
| rs4971849 | 2 | 49642745 | G/C | 0.060168 | 0.011835 | -0.049751 | 0.024148 | -0.067179 | 0.022128 | 0.003175 | 0.005555 | -0.032916 | 0.011388 | 0.018911 | 0.010391 | 25.846 | No |
| rs2943635 | 2 | 227077377 | T/C | -0.068758 | 0.011697 | 0.048662 | 0.023499 | -0.001577 | 0.021390 | 0.000083 | 0.005487 | -0.007419 | 0.011075 | 0.005455 | 0.010117 | 34.554 | Yes |
| rs4731702 | 7 | 130433384 | T/C | 0.051245 | 0.010444 | -0.050303 | 0.021134 | 0.017568 | 0.019580 | -0.002521 | 0.004880 | 0.006461 | 0.009952 | -0.001555 | 0.009219 | 24.075 | No |
| rs4240624 | 8 | 9184231 | A/G | 0.105360 | 0.018439 | -0.064099 | 0.036454 | 0.060976 | 0.033916 | 0.009098 | 0.008599 | 0.007784 | 0.017167 | -0.030055 | 0.015918 | 32.650 | Yes |
| rs1801177 | 8 | 19805708 | A/G | -0.256929 | 0.038484 | 0.103647 | 0.078649 | -0.006103 | 0.070856 | -0.013838 | 0.018022 | 0.004852 | 0.036537 | 0.024050 | 0.032876 | 44.572 | Yes |
| rs13702 | 8 | 19824492 | C/T | 0.132776 | 0.011593 | -0.035480 | 0.023366 | 0.033538 | 0.022001 | 0.009699 | 0.005416 | -0.012044 | 0.010979 | -0.010009 | 0.010313 | 131.174 | Yes |
| rs72691630 | 8 | 144297787 | A/G | 0.069190 | 0.013658 | -0.065667 | 0.027853 | 0.006801 | 0.025859 | -0.002700 | 0.006419 | 0.012382 | 0.013103 | -0.009225 | 0.012115 | 25.663 | No |
| rs7024300 | 9 | 107589567 | T/C | 0.146815 | 0.030774 | 0.000041 | 0.063162 | -0.067286 | 0.060584 | 0.019073 | 0.014487 | -0.066356 | 0.029556 | 0.032864 | 0.027910 | 22.760 | No |
| rs3890182 | 9 | 107647655 | A/G | -0.099222 | 0.015690 | -0.015779 | 0.032053 | 0.048271 | 0.029791 | -0.007343 | 0.007359 | 0.006725 | 0.015140 | -0.000236 | 0.014038 | 39.992 | Yes |
| rs2692825 | 10 | 7254272 | A/G | 0.054902 | 0.011104 | -0.082733 | 0.022384 | -0.013632 | 0.020269 | 0.003794 | 0.005198 | 0.000767 | 0.010556 | -0.010451 | 0.009571 | 24.447 | No |
| rs10838687 | 11 | 47312892 | G/T | 0.062381 | 0.012892 | -0.023862 | 0.026340 | 0.001631 | 0.024374 | 0.010546 | 0.006041 | -0.021625 | 0.012286 | 0.000746 | 0.011379 | 23.413 | No |
| rs174535 | 11 | 61551356 | C/T | -0.067173 | 0.010906 | -0.004843 | 0.021940 | 0.010972 | 0.020412 | -0.011125 | 0.005112 | 0.020095 | 0.010344 | -0.000381 | 0.009603 | 37.937 | Yes |
| rs964184 | 11 | 116648917 | C/G | 0.107617 | 0.015283 | 0.024227 | 0.030779 | -0.003468 | 0.028778 | -0.005468 | 0.007141 | -0.001938 | 0.014506 | 0.019492 | 0.013522 | 49.584 | Yes |
| rs10773112 | 12 | 125338529 | T/C | 0.061032 | 0.011552 | -0.014909 | 0.023111 | -0.028098 | 0.021347 | -0.003308 | 0.005411 | -0.009067 | 0.010830 | 0.012038 | 0.010030 | 27.913 | No |
| rs35853021 | 15 | 58680643 | T/G | 0.109185 | 0.010785 | -0.031972 | 0.022055 | 0.046431 | 0.020785 | -0.004189 | 0.005065 | 0.000620 | 0.010347 | 0.007086 | 0.009721 | 102.491 | Yes |
| rs1800588 | 15 | 58723675 | T/C | 0.133179 | 0.012547 | 0.006470 | 0.025863 | -0.004677 | 0.024160 | 0.008959 | 0.005891 | 0.006979 | 0.012132 | -0.022116 | 0.011349 | 112.666 | Yes |
| rs62015780 | 16 | 6079213 | G/A | -0.095865 | 0.019617 | 0.128257 | 0.038823 | 0.046608 | 0.036670 | 0.017635 | 0.009188 | -0.023434 | 0.018377 | -0.011747 | 0.017368 | 23.881 | No |
| rs3764261 | 16 | 56993324 | A/C | 0.252993 | 0.011114 | 0.014434 | 0.022594 | -0.006773 | 0.021160 | 0.002540 | 0.005205 | -0.006632 | 0.010631 | -0.001244 | 0.009922 | 518.175 | Yes |
| rs5880 | 16 | 57015091 | C/G | -0.302936 | 0.022508 | 0.007362 | 0.045371 | 0.015937 | 0.042271 | -0.006130 | 0.010517 | -0.000348 | 0.021519 | 0.017963 | 0.019971 | 181.146 | Yes |
| rs255053 | 16 | 68020492 | A/G | 0.072556 | 0.013784 | -0.026841 | 0.027831 | -0.020397 | 0.025567 | 0.006803 | 0.006459 | 0.000584 | 0.013047 | -0.010914 | 0.011993 | 27.707 | No |
| rs72836561 | 17 | 41926126 | T/C | -0.201481 | 0.030400 | -0.017654 | 0.059675 | 0.044747 | 0.055711 | -0.010875 | 0.014040 | 0.015556 | 0.028106 | 0.006188 | 0.026362 | 43.926 | Yes |
| rs77960347 | 18 | 47109955 | G/A | 0.348165 | 0.046292 | -0.077525 | 0.096937 | 0.008900 | 0.089154 | 0.039714 | 0.021621 | 0.043982 | 0.044795 | -0.114234 | 0.041262 | 56.566 | Yes |
| rs2156552 | 18 | 47181668 | T/A | 0.090049 | 0.013627 | -0.018463 | 0.028135 | 0.027736 | 0.026517 | -0.004291 | 0.006369 | -0.008339 | 0.013195 | 0.014747 | 0.012441 | 43.667 | Yes |
| rs116843064 | 19 | 8429323 | A/G | 0.279099 | 0.038332 | 0.004085 | 0.082511 | -0.091282 | 0.076306 | -0.010911 | 0.017764 | 0.019975 | 0.038235 | 0.002861 | 0.035150 | 53.014 | Yes |
| rs429358 | 19 | 45411941 | C/T | -0.078043 | 0.014318 | 0.043644 | 0.029096 | -0.057728 | 0.027077 | 0.001134 | 0.006708 | -0.005747 | 0.013712 | 0.003626 | 0.012767 | 29.710 | No |
| rs7412 | 19 | 45412079 | T/C | 0.121307 | 0.018900 | -0.070293 | 0.039127 | -0.026686 | 0.036259 | -0.004305 | 0.008862 | 0.010572 | 0.018298 | -0.006682 | 0.016989 | 41.195 | Yes |
| rs35577563 | 19 | 45504349 | G/C | 0.056187 | 0.010854 | -0.025301 | 0.022143 | -0.000898 | 0.020600 | 0.000525 | 0.005089 | 0.006753 | 0.010398 | -0.008851 | 0.009651 | 26.797 | No |
| rs7679 | 20 | 44576502 | C/T | -0.078860 | 0.013247 | 0.018543 | 0.027105 | 0.000259 | 0.025388 | 0.004530 | 0.006242 | -0.012530 | 0.012789 | 0.005623 | 0.011981 | 35.439 | Yes |

**Table S418:** HDL cholesterol $\rightarrow$ Ever used cannabis (33 SNPs, 19 at the stricter selection threshold)

| | | | | Exposure | | | | | | Outcome | | | | | | | |
|---|---|---|---|---|---|---|---|---|---|---|---|---|---|---|---|---|---|
| SNP | Chr | Position (bp) | EA/OA | $\hat{\gamma}_o$ | SE | $\hat{\gamma}_f$ | SE | $\hat{\gamma}_m$ | SE | $\hat{\beta}_o$ | SE | $\hat{\beta}_f$ | SE | $\hat{\beta}_m$ | SE | $F$ | Strict |
| rs9433752 | 1 | 101718276 | A/G | -0.068013 | 0.013555 | 0.092002 | 0.027486 | 0.028284 | 0.025624 | 0.001830 | 0.008916 | -0.008328 | 0.017922 | -0.000422 | 0.016557 | 25.176 | No |
| rs4846914 | 1 | 230295691 | A/G | 0.066701 | 0.010624 | 0.022374 | 0.021342 | -0.021225 | 0.020248 | -0.009988 | 0.006966 | 0.024452 | 0.014098 | -0.005458 | 0.013228 | 39.417 | Yes |
| rs7557067 | 2 | 21208211 | G/A | 0.074588 | 0.012325 | -0.052716 | 0.025192 | 0.025477 | 0.023669 | -0.002056 | 0.008004 | 0.001184 | 0.016480 | 0.008384 | 0.015549 | 36.624 | Yes |
| rs57655227 | 2 | 33703788 | T/C | -0.064548 | 0.013489 | 0.052310 | 0.027339 | 0.066222 | 0.025205 | -0.005974 | 0.008807 | -0.006512 | 0.017795 | 0.012009 | 0.016452 | 22.898 | No |
| rs12620992 | 2 | 46556761 | C/G | -0.051972 | 0.010962 | 0.049252 | 0.022268 | 0.037127 | 0.020276 | 0.002065 | 0.007290 | -0.017596 | 0.014776 | 0.013872 | 0.013426 | 22.478 | No |
| rs4971849 | 2 | 49642745 | G/C | 0.060168 | 0.011835 | -0.049751 | 0.024148 | -0.067179 | 0.022128 | -0.006093 | 0.007698 | 0.021630 | 0.015955 | -0.005589 | 0.014582 | 25.846 | No |
| rs2943635 | 2 | 227077377 | T/C | -0.068758 | 0.011697 | 0.048662 | 0.023499 | -0.001577 | 0.021390 | -0.012609 | 0.007620 | -0.014408 | 0.015171 | 0.035055 | 0.013840 | 34.554 | Yes |
| rs4731702 | 7 | 130433384 | T/C | 0.051245 | 0.010444 | -0.050303 | 0.021134 | 0.017568 | 0.019580 | -0.006590 | 0.006835 | 0.019834 | 0.013979 | -0.007231 | 0.012941 | 24.075 | No |
| rs4240624 | 8 | 9184231 | A/G | 0.105360 | 0.018439 | -0.064099 | 0.036454 | 0.060976 | 0.033916 | 0.017231 | 0.011952 | -0.032309 | 0.023785 | 0.006155 | 0.022022 | 32.650 | Yes |
| rs1801177 | 8 | 19805708 | A/G | -0.256929 | 0.038484 | 0.103647 | 0.078649 | -0.006103 | 0.070856 | -0.024875 | 0.024424 | 0.042608 | 0.047938 | 0.013633 | 0.042186 | 44.572 | Yes |
| rs13702 | 8 | 19824492 | C/T | 0.132776 | 0.011593 | -0.035480 | 0.023366 | 0.033538 | 0.022001 | 0.003604 | 0.007637 | 0.009998 | 0.015219 | -0.016681 | 0.014226 | 131.174 | Yes |
| rs72691630 | 8 | 144297787 | A/G | 0.069190 | 0.013658 | -0.065667 | 0.027853 | 0.006801 | 0.025859 | -0.003238 | 0.008956 | -0.020291 | 0.018075 | 0.026775 | 0.016712 | 25.663 | No |
| rs7024300 | 9 | 107589567 | T/C | 0.146815 | 0.030774 | 0.000041 | 0.063162 | -0.067286 | 0.060584 | -0.001944 | 0.019693 | -0.017711 | 0.039421 | 0.034418 | 0.037161 | 22.760 | No |
| rs3890182 | 9 | 107647655 | A/G | -0.099222 | 0.015690 | -0.015779 | 0.032053 | 0.048271 | 0.029791 | -0.007829 | 0.010325 | -0.019076 | 0.021381 | 0.030150 | 0.019781 | 39.992 | Yes |
| rs2692825 | 10 | 7254272 | A/G | 0.054902 | 0.011104 | -0.082733 | 0.022384 | -0.013632 | 0.020269 | -0.007855 | 0.007315 | 0.012735 | 0.014529 | 0.001301 | 0.013307 | 24.447 | No |
| rs10838687 | 11 | 47312892 | G/T | 0.062381 | 0.012892 | -0.023862 | 0.026340 | 0.001631 | 0.024374 | 0.007857 | 0.008400 | -0.018308 | 0.017161 | 0.001502 | 0.015799 | 23.413 | No |
| rs174535 | 11 | 61551356 | C/T | -0.067173 | 0.010906 | -0.004843 | 0.021940 | 0.010972 | 0.020412 | 0.005112 | 0.007215 | -0.006112 | 0.014313 | 0.000045 | 0.013325 | 37.937 | Yes |
| rs964184 | 11 | 116648917 | C/G | 0.107617 | 0.015283 | 0.024227 | 0.030779 | -0.003468 | 0.028778 | 0.007591 | 0.010110 | -0.006604 | 0.020217 | -0.008178 | 0.018794 | 49.584 | Yes |
| rs10773112 | 12 | 125338529 | T/C | 0.061032 | 0.011552 | -0.014909 | 0.023111 | -0.028098 | 0.021347 | 0.010562 | 0.007482 | -0.000059 | 0.015366 | -0.018215 | 0.014096 | 27.913 | No |
| rs35853021 | 15 | 58680643 | T/G | 0.109185 | 0.010785 | -0.031972 | 0.022055 | 0.046431 | 0.020785 | -0.004086 | 0.007045 | 0.023759 | 0.014417 | -0.011654 | 0.013629 | 102.491 | Yes |
| rs1800588 | 15 | 58723675 | T/C | 0.133179 | 0.012547 | 0.006470 | 0.025863 | -0.004677 | 0.024160 | 0.004764 | 0.008145 | 0.046224 | 0.016685 | -0.050095 | 0.015793 | 112.666 | Yes |
| rs62015780 | 16 | 6079213 | G/A | -0.095865 | 0.019617 | 0.128257 | 0.038823 | 0.046608 | 0.036670 | 0.009465 | 0.012662 | -0.029937 | 0.025113 | 0.009534 | 0.024125 | 23.881 | No |
| rs3764261 | 16 | 56993324 | A/C | 0.252993 | 0.011114 | 0.014434 | 0.022594 | -0.006773 | 0.021160 | -0.008508 | 0.007269 | 0.017687 | 0.014685 | -0.001712 | 0.013839 | 518.175 | Yes |
| rs5880 | 16 | 57015091 | C/G | -0.302936 | 0.022508 | 0.007362 | 0.045371 | 0.015937 | 0.042271 | 0.002355 | 0.014563 | -0.011273 | 0.031520 | 0.017809 | 0.029533 | 181.146 | Yes |
| rs255053 | 16 | 68020492 | A/G | 0.072556 | 0.013784 | -0.026841 | 0.027831 | -0.020397 | 0.025567 | -0.006207 | 0.009049 | 0.037588 | 0.018199 | -0.021547 | 0.016855 | 27.707 | No |
| rs72836561 | 17 | 41926126 | T/C | -0.201481 | 0.030400 | -0.017654 | 0.059675 | 0.044747 | 0.055711 | -0.031920 | 0.019262 | 0.031581 | 0.039817 | 0.050297 | 0.037417 | 43.926 | Yes |
| rs77960347 | 18 | 47109955 | G/A | 0.348165 | 0.046292 | -0.077525 | 0.096937 | 0.008900 | 0.089154 | 0.008038 | 0.030213 | -0.011817 | 0.062109 | 0.009658 | 0.057941 | 56.566 | Yes |
| rs2156552 | 18 | 47181668 | T/A | 0.090049 | 0.013627 | -0.018463 | 0.028135 | 0.027736 | 0.026517 | -0.009387 | 0.008889 | 0.013035 | 0.018333 | 0.004946 | 0.017166 | 43.667 | Yes |
| rs116843064 | 19 | 8429323 | A/G | 0.279099 | 0.038332 | 0.004085 | 0.082511 | -0.091282 | 0.076306 | 0.005447 | 0.024696 | -0.003952 | 0.051707 | -0.013045 | 0.047832 | 53.014 | Yes |
| rs429358 | 19 | 45411941 | C/T | -0.078043 | 0.014318 | 0.043644 | 0.029096 | -0.057728 | 0.027077 | -0.001235 | 0.009289 | 0.026187 | 0.019205 | -0.025273 | 0.017742 | 29.710 | No |
| rs7412 | 19 | 45412079 | T/C | 0.121307 | 0.018900 | -0.070293 | 0.039127 | -0.026686 | 0.036259 | -0.007858 | 0.012316 | 0.008736 | 0.024752 | 0.001703 | 0.023128 | 41.195 | Yes |
| rs35577563 | 19 | 45504349 | G/C | 0.056187 | 0.010854 | -0.025301 | 0.022143 | -0.000898 | 0.020600 | -0.000303 | 0.007118 | 0.003330 | 0.014552 | -0.002508 | 0.013466 | 26.797 | No |
| rs7679 | 20 | 44576502 | C/T | -0.078860 | 0.013247 | 0.018543 | 0.027105 | 0.000259 | 0.025388 | 0.008604 | 0.008828 | -0.005174 | 0.017796 | -0.015512 | 0.016598 | 35.439 | Yes |

**Table S419:** HDL cholesterol $\rightarrow$ $FEV_1$ (33 SNPs, 19 at the stricter selection threshold)

| | | | | Exposure | | | | | | Outcome | | | | | | | |
|---|---|---|---|---|---|---|---|---|---|---|---|---|---|---|---|---|---|
| SNP | Chr | Position (bp) | EA/OA | $\hat{\gamma}_o$ | SE | $\hat{\gamma}_f$ | SE | $\hat{\gamma}_m$ | SE | $\hat{\beta}_o$ | SE | $\hat{\beta}_f$ | SE | $\hat{\beta}_m$ | SE | $F$ | Strict |
| rs9433752 | 1 | 101718276 | A/G | -0.068013 | 0.013555 | 0.092002 | 0.027486 | 0.028284 | 0.025624 | -0.012125 | 0.011994 | 0.006570 | 0.024282 | 0.011609 | 0.022546 | 25.176 | No |
| rs4846914 | 1 | 230295691 | A/G | 0.066701 | 0.010624 | 0.022374 | 0.021342 | -0.021225 | 0.020248 | -0.009784 | 0.009409 | 0.040022 | 0.018812 | -0.023514 | 0.017734 | 39.417 | Yes |
| rs7557067 | 2 | 21208211 | G/A | 0.074588 | 0.012325 | -0.052716 | 0.025192 | 0.025477 | 0.023669 | 0.001285 | 0.010887 | 0.008628 | 0.022075 | -0.017890 | 0.020632 | 36.624 | Yes |
| rs57655227 | 2 | 33703788 | T/C | -0.064548 | 0.013489 | 0.052310 | 0.027339 | 0.066222 | 0.025205 | -0.019231 | 0.011892 | -0.003501 | 0.024045 | 0.037101 | 0.022186 | 22.898 | No |
| rs12620992 | 2 | 46556761 | C/G | -0.051972 | 0.010962 | 0.049252 | 0.022268 | 0.037127 | 0.020276 | 0.002088 | 0.009743 | -0.049746 | 0.019652 | 0.039854 | 0.017831 | 22.478 | No |
| rs4971849 | 2 | 49642745 | G/C | 0.060168 | 0.011835 | -0.049751 | 0.024148 | -0.067179 | 0.022128 | 0.011653 | 0.010503 | -0.013082 | 0.021333 | 0.003667 | 0.019446 | 25.846 | No |
| rs2943635 | 2 | 227077377 | T/C | -0.068758 | 0.011697 | 0.048662 | 0.023499 | -0.001577 | 0.021390 | -0.012203 | 0.010368 | 0.050008 | 0.020659 | -0.022911 | 0.018847 | 34.554 | Yes |
| rs4731702 | 7 | 130433384 | T/C | 0.051245 | 0.010444 | -0.050303 | 0.021134 | 0.017568 | 0.019580 | 0.005289 | 0.009220 | -0.006373 | 0.018583 | 0.003583 | 0.017209 | 24.075 | No |
| rs4240624 | 8 | 9184231 | A/G | 0.105360 | 0.018439 | -0.064099 | 0.036454 | 0.060976 | 0.033916 | -0.036234 | 0.016246 | 0.029697 | 0.032040 | 0.042025 | 0.029710 | 32.650 | Yes |
| rs1801177 | 8 | 19805708 | A/G | -0.256929 | 0.038484 | 0.103647 | 0.078649 | -0.006103 | 0.070856 | 0.049717 | 0.033997 | -0.081768 | 0.068374 | -0.013280 | 0.061397 | 44.572 | Yes |
| rs13702 | 8 | 19824492 | C/T | 0.132776 | 0.011593 | -0.035480 | 0.023366 | 0.033538 | 0.022001 | 0.001144 | 0.010238 | 0.019452 | 0.020550 | -0.023755 | 0.019284 | 131.174 | Yes |
| rs72691630 | 8 | 144297787 | A/G | 0.069190 | 0.013658 | -0.065667 | 0.027853 | 0.006801 | 0.025859 | 0.005478 | 0.012094 | 0.008586 | 0.024529 | -0.012774 | 0.022658 | 25.663 | No |
| rs7024300 | 9 | 107589567 | T/C | 0.146815 | 0.030774 | 0.000041 | 0.063162 | -0.067286 | 0.060584 | -0.040289 | 0.027267 | 0.039370 | 0.054882 | 0.042793 | 0.051818 | 22.760 | No |
| rs3890182 | 9 | 107647655 | A/G | -0.099222 | 0.015690 | -0.015779 | 0.032053 | 0.048271 | 0.029791 | -0.015832 | 0.013901 | 0.059528 | 0.028192 | -0.032690 | 0.026150 | 39.992 | Yes |
| rs2692825 | 10 | 7254272 | A/G | 0.054902 | 0.011104 | -0.082733 | 0.022384 | -0.013632 | 0.020269 | -0.006569 | 0.009805 | -0.018884 | 0.019712 | 0.028436 | 0.017867 | 24.447 | No |
| rs10838687 | 11 | 47312892 | G/T | 0.062381 | 0.012892 | -0.023862 | 0.026340 | 0.001631 | 0.024374 | -0.013342 | 0.011401 | 0.016236 | 0.023016 | 0.019232 | 0.021296 | 23.413 | No |
| rs174535 | 11 | 61551356 | C/T | -0.067173 | 0.010906 | -0.004843 | 0.021940 | 0.010972 | 0.020412 | 0.000914 | 0.009674 | -0.008846 | 0.019372 | 0.007487 | 0.017991 | 37.937 | Yes |
| rs964184 | 11 | 116648917 | C/G | 0.107617 | 0.015283 | 0.024227 | 0.030779 | -0.003468 | 0.028778 | -0.009549 | 0.013554 | -0.010219 | 0.027242 | 0.030363 | 0.025354 | 49.584 | Yes |
| rs10773112 | 12 | 125338529 | T/C | 0.061032 | 0.011552 | -0.014909 | 0.023111 | -0.028098 | 0.021347 | 0.013999 | 0.010231 | -0.004332 | 0.020254 | -0.020649 | 0.018703 | 27.913 | No |
| rs35853021 | 15 | 58680643 | T/G | 0.109185 | 0.010785 | -0.031972 | 0.022055 | 0.046431 | 0.020785 | -0.002714 | 0.009567 | -0.003611 | 0.019392 | 0.011855 | 0.018240 | 102.491 | Yes |
| rs1800588 | 15 | 58723675 | T/C | 0.133179 | 0.012547 | 0.006470 | 0.025863 | -0.004677 | 0.024160 | 0.016977 | 0.011147 | -0.021626 | 0.022736 | -0.004744 | 0.021281 | 112.666 | Yes |
| rs62015780 | 16 | 6079213 | G/A | -0.095865 | 0.019617 | 0.128257 | 0.038823 | 0.046608 | 0.036670 | -0.001111 | 0.017353 | -0.028578 | 0.034242 | 0.034639 | 0.032442 | 23.881 | No |
| rs3764261 | 16 | 56993324 | A/C | 0.252993 | 0.011114 | 0.014434 | 0.022594 | -0.006773 | 0.021160 | 0.032878 | 0.009844 | -0.037822 | 0.019857 | -0.019336 | 0.018517 | 518.175 | Yes |
| rs5880 | 16 | 57015091 | C/G | -0.302936 | 0.022508 | 0.007362 | 0.045371 | 0.015937 | 0.042271 | -0.009597 | 0.019939 | -0.009681 | 0.040159 | 0.015185 | 0.037340 | 181.146 | Yes |
| rs255053 | 16 | 68020492 | A/G | 0.072556 | 0.013784 | -0.026841 | 0.027831 | -0.020397 | 0.025567 | -0.005303 | 0.012205 | 0.005870 | 0.024504 | 0.009905 | 0.022488 | 27.707 | No |
| rs72836561 | 17 | 41926126 | T/C | -0.201481 | 0.030400 | -0.017654 | 0.059675 | 0.044747 | 0.055711 | 0.012144 | 0.026687 | -0.081196 | 0.052408 | 0.076481 | 0.049245 | 43.926 | Yes |
| rs77960347 | 18 | 47109955 | G/A | 0.348165 | 0.046292 | -0.077525 | 0.096937 | 0.008900 | 0.089154 | -0.068504 | 0.040666 | 0.114568 | 0.084888 | 0.012016 | 0.077734 | 56.566 | Yes |
| rs2156552 | 18 | 47181668 | T/A | 0.090049 | 0.013627 | -0.018463 | 0.028135 | 0.027736 | 0.026517 | 0.002135 | 0.012011 | 0.021661 | 0.024617 | -0.028646 | 0.023184 | 43.667 | Yes |
| rs116843064 | 19 | 8429323 | A/G | 0.279099 | 0.038332 | 0.004085 | 0.082511 | -0.091282 | 0.076306 | 0.014013 | 0.033802 | 0.076363 | 0.072537 | -0.098542 | 0.066404 | 53.014 | Yes |
| rs429358 | 19 | 45411941 | C/T | -0.078043 | 0.014318 | 0.043644 | 0.029096 | -0.057728 | 0.027077 | -0.014864 | 0.012625 | 0.073489 | 0.025526 | -0.033232 | 0.023768 | 29.710 | No |
| rs7412 | 19 | 45412079 | T/C | 0.121307 | 0.018900 | -0.070293 | 0.039127 | -0.026686 | 0.036259 | 0.001245 | 0.016776 | -0.021843 | 0.034572 | 0.007394 | 0.032119 | 41.195 | Yes |
| rs35577563 | 19 | 45504349 | G/C | 0.056187 | 0.010854 | -0.025301 | 0.022143 | -0.000898 | 0.020600 | 0.014437 | 0.009623 | -0.045439 | 0.019464 | 0.021977 | 0.018033 | 26.797 | No |
| rs7679 | 20 | 44576502 | C/T | -0.078860 | 0.013247 | 0.018543 | 0.027105 | 0.000259 | 0.025388 | 0.018612 | 0.011783 | -0.004990 | 0.023919 | -0.029738 | 0.022331 | 35.439 | Yes |

**Table S420:** HDL cholesterol $\rightarrow$ Hay fever (33 SNPs, 19 at the stricter selection threshold)

| | | | | Exposure | | | | | | Outcome | | | | | | | |
|---|---|---|---|---|---|---|---|---|---|---|---|---|---|---|---|---|---|
| SNP | Chr | Position (bp) | EA/OA | $\hat{\gamma}_o$ | SE | $\hat{\gamma}_f$ | SE | $\hat{\gamma}_m$ | SE | $\hat{\beta}_o$ | SE | $\hat{\beta}_f$ | SE | $\hat{\beta}_m$ | SE | $F$ | Strict |
| rs9433752 | 1 | 101718276 | A/G | -0.068013 | 0.013555 | 0.092002 | 0.027486 | 0.028284 | 0.025624 | 0.006842 | 0.005219 | -0.013865 | 0.010742 | -0.001262 | 0.010008 | 25.176 | No |
| rs4846914 | 1 | 230295691 | A/G | 0.066701 | 0.010624 | 0.022374 | 0.021342 | -0.021225 | 0.020248 | 0.001457 | 0.004077 | -0.006701 | 0.008317 | 0.003730 | 0.007879 | 39.417 | Yes |
| rs7557067 | 2 | 21208211 | G/A | 0.074588 | 0.012325 | -0.052716 | 0.025192 | 0.025477 | 0.023669 | -0.005803 | 0.004723 | 0.013901 | 0.009766 | 0.000178 | 0.009182 | 36.624 | Yes |
| rs57655227 | 2 | 33703788 | T/C | -0.064548 | 0.013489 | 0.052310 | 0.027339 | 0.066222 | 0.025205 | 0.001803 | 0.005150 | 0.005145 | 0.010672 | -0.002386 | 0.009878 | 22.898 | No |
| rs12620992 | 2 | 46556761 | C/G | -0.051972 | 0.010962 | 0.049252 | 0.022268 | 0.037127 | 0.020276 | -0.001694 | 0.004243 | -0.002781 | 0.008697 | 0.003623 | 0.007939 | 22.478 | No |
| rs4971849 | 2 | 49642745 | G/C | 0.060168 | 0.011835 | -0.049751 | 0.024148 | -0.067179 | 0.022128 | -0.003676 | 0.004573 | -0.005433 | 0.009441 | 0.013933 | 0.008638 | 25.846 | No |
| rs2943635 | 2 | 227077377 | T/C | -0.068758 | 0.011697 | 0.048662 | 0.023499 | -0.001577 | 0.021390 | 0.003715 | 0.004518 | -0.002573 | 0.009147 | -0.001391 | 0.008401 | 34.554 | Yes |
| rs4731702 | 7 | 130433384 | T/C | 0.051245 | 0.010444 | -0.050303 | 0.021134 | 0.017568 | 0.019580 | -0.000930 | 0.004003 | 0.005082 | 0.008281 | -0.002589 | 0.007685 | 24.075 | No |
| rs4240624 | 8 | 9184231 | A/G | 0.105360 | 0.018439 | -0.064099 | 0.036454 | 0.060976 | 0.033916 | 0.005920 | 0.007085 | -0.003325 | 0.014346 | -0.004496 | 0.013312 | 32.650 | Yes |
| rs1801177 | 8 | 19805708 | A/G | -0.256929 | 0.038484 | 0.103647 | 0.078649 | -0.006103 | 0.070856 | -0.007650 | 0.014964 | 0.044517 | 0.030744 | -0.023104 | 0.027578 | 44.572 | Yes |
| rs13702 | 8 | 19824492 | C/T | 0.132776 | 0.011593 | -0.035480 | 0.023366 | 0.033538 | 0.022001 | -0.000779 | 0.004439 | 0.014256 | 0.009109 | -0.010213 | 0.008588 | 131.174 | Yes |
| rs72691630 | 8 | 144297787 | A/G | 0.069190 | 0.013658 | -0.065667 | 0.027853 | 0.006801 | 0.025859 | -0.004162 | 0.005280 | -0.005005 | 0.010842 | 0.010315 | 0.010043 | 25.663 | No |
| rs7024300 | 9 | 107589567 | T/C | 0.146815 | 0.030774 | 0.000041 | 0.063162 | -0.067286 | 0.060584 | 0.006756 | 0.011951 | -0.014648 | 0.024966 | 0.003547 | 0.023681 | 22.760 | No |
| rs3890182 | 9 | 107647655 | A/G | -0.099222 | 0.015690 | -0.015779 | 0.032053 | 0.048271 | 0.029791 | 0.003165 | 0.006031 | -0.008938 | 0.012479 | 0.005248 | 0.011657 | 39.992 | Yes |
| rs2692825 | 10 | 7254272 | A/G | 0.054902 | 0.011104 | -0.082733 | 0.022384 | -0.013632 | 0.020269 | 0.004559 | 0.004278 | -0.000886 | 0.008823 | -0.005818 | 0.008019 | 24.447 | No |
| rs10838687 | 11 | 47312892 | G/T | 0.062381 | 0.012892 | -0.023862 | 0.026340 | 0.001631 | 0.024374 | -0.004436 | 0.004953 | -0.004075 | 0.010179 | 0.013539 | 0.009411 | 23.413 | No |
| rs174535 | 11 | 61551356 | C/T | -0.067173 | 0.010906 | -0.004843 | 0.021940 | 0.010972 | 0.020412 | -0.007094 | 0.004186 | 0.015264 | 0.008508 | -0.007144 | 0.007895 | 37.937 | Yes |
| rs964184 | 11 | 116648917 | C/G | 0.107617 | 0.015283 | 0.024227 | 0.030779 | -0.003468 | 0.028778 | -0.011575 | 0.005835 | 0.010431 | 0.011971 | 0.010052 | 0.011188 | 49.584 | Yes |
| rs10773112 | 12 | 125338529 | T/C | 0.061032 | 0.011552 | -0.014909 | 0.023111 | -0.028098 | 0.021347 | -0.002139 | 0.004430 | 0.008733 | 0.008985 | -0.006783 | 0.008334 | 27.913 | No |
| rs35853021 | 15 | 58680643 | T/G | 0.109185 | 0.010785 | -0.031972 | 0.022055 | 0.046431 | 0.020785 | -0.005451 | 0.004153 | 0.003914 | 0.008548 | 0.004025 | 0.008088 | 102.491 | Yes |
| rs1800588 | 15 | 58723675 | T/C | 0.133179 | 0.012547 | 0.006470 | 0.025863 | -0.004677 | 0.024160 | 0.007225 | 0.004829 | -0.027054 | 0.010116 | 0.013760 | 0.009507 | 112.666 | Yes |
| rs62015780 | 16 | 6079213 | G/A | -0.095865 | 0.019617 | 0.128257 | 0.038823 | 0.046608 | 0.036670 | 0.003925 | 0.007483 | -0.018681 | 0.015048 | 0.010680 | 0.014337 | 23.881 | No |
| rs3764261 | 16 | 56993324 | A/C | 0.252993 | 0.011114 | 0.014434 | 0.022594 | -0.006773 | 0.021160 | -0.004812 | 0.004268 | 0.018123 | 0.008792 | -0.006829 | 0.008218 | 518.175 | Yes |
| rs5880 | 16 | 57015091 | C/G | -0.302936 | 0.022508 | 0.007362 | 0.045371 | 0.015937 | 0.042271 | -0.006337 | 0.008555 | 0.003902 | 0.017518 | 0.014828 | 0.016342 | 181.146 | Yes |
| rs255053 | 16 | 68020492 | A/G | 0.072556 | 0.013784 | -0.026841 | 0.027831 | -0.020397 | 0.025567 | -0.003957 | 0.005298 | -0.002411 | 0.010837 | 0.005367 | 0.010020 | 27.707 | No |
| rs72836561 | 17 | 41926126 | T/C | -0.201481 | 0.030400 | -0.017654 | 0.059675 | 0.044747 | 0.055711 | -0.028007 | 0.011472 | 0.046483 | 0.023164 | 0.001873 | 0.021651 | 43.926 | Yes |
| rs77960347 | 18 | 47109955 | G/A | 0.348165 | 0.046292 | -0.077525 | 0.096937 | 0.008900 | 0.089154 | -0.013951 | 0.017658 | -0.002870 | 0.036707 | 0.031380 | 0.034083 | 56.566 | Yes |
| rs2156552 | 18 | 47181668 | T/A | 0.090049 | 0.013627 | -0.018463 | 0.028135 | 0.027736 | 0.026517 | -0.002593 | 0.005230 | 0.004453 | 0.010964 | -0.000444 | 0.010337 | 43.667 | Yes |
| rs116843064 | 19 | 8429323 | A/G | 0.279099 | 0.038332 | 0.004085 | 0.082511 | -0.091282 | 0.076306 | -0.011822 | 0.014512 | 0.033165 | 0.031343 | 0.003735 | 0.029376 | 53.014 | Yes |
| rs429358 | 19 | 45411941 | C/T | -0.078043 | 0.014318 | 0.043644 | 0.029096 | -0.057728 | 0.027077 | -0.004073 | 0.005489 | -0.006016 | 0.011337 | 0.010531 | 0.010595 | 29.710 | No |
| rs7412 | 19 | 45412079 | T/C | 0.121307 | 0.018900 | -0.070293 | 0.039127 | -0.026686 | 0.036259 | 0.004906 | 0.007221 | -0.030256 | 0.015026 | 0.014770 | 0.013923 | 41.195 | Yes |
| rs35577563 | 19 | 45504349 | G/C | 0.056187 | 0.010854 | -0.025301 | 0.022143 | -0.000898 | 0.020600 | 0.006389 | 0.004176 | -0.007785 | 0.008634 | -0.008860 | 0.008025 | 26.797 | No |
| rs7679 | 20 | 44576502 | C/T | -0.078860 | 0.013247 | 0.018543 | 0.027105 | 0.000259 | 0.025388 | 0.007973 | 0.005126 | -0.000687 | 0.010706 | -0.017935 | 0.010011 | 35.439 | Yes |

**Table S421:** HDL cholesterol $\rightarrow$ Height (33 SNPs, 19 at the stricter selection threshold)

| | | | | Exposure | | | | | | Outcome | | | | | | | |
|---|---|---|---|---|---|---|---|---|---|---|---|---|---|---|---|---|---|
| SNP | Chr | Position (bp) | EA/OA | $\hat{\gamma}_o$ | SE | $\hat{\gamma}_f$ | SE | $\hat{\gamma}_m$ | SE | $\hat{\beta}_o$ | SE | $\hat{\beta}_f$ | SE | $\hat{\beta}_m$ | SE | $F$ | Strict |
| rs9433752 | 1 | 101718276 | A/G | -0.068013 | 0.013555 | 0.092002 | 0.027486 | 0.028284 | 0.025624 | -0.013724 | 0.010744 | 0.016406 | 0.021357 | -0.000822 | 0.019926 | 25.176 | No |
| rs4846914 | 1 | 230295691 | A/G | 0.066701 | 0.010624 | 0.022374 | 0.021342 | -0.021225 | 0.020248 | 0.005430 | 0.008405 | -0.023326 | 0.016505 | 0.031375 | 0.015669 | 39.417 | Yes |
| rs7557067 | 2 | 21208211 | G/A | 0.074588 | 0.012325 | -0.052716 | 0.025192 | 0.025477 | 0.023669 | -0.004155 | 0.009738 | -0.001103 | 0.019457 | 0.007702 | 0.018310 | 36.624 | Yes |
| rs57655227 | 2 | 33703788 | T/C | -0.064548 | 0.013489 | 0.052310 | 0.027339 | 0.066222 | 0.025205 | 0.015020 | 0.010685 | -0.031006 | 0.021134 | 0.011918 | 0.019599 | 22.898 | No |
| rs12620992 | 2 | 46556761 | C/G | -0.051972 | 0.010962 | 0.049252 | 0.022268 | 0.037127 | 0.020276 | -0.005785 | 0.008555 | 0.017277 | 0.017083 | 0.001152 | 0.015640 | 22.478 | No |
| rs4971849 | 2 | 49642745 | G/C | 0.060168 | 0.011835 | -0.049751 | 0.024148 | -0.067179 | 0.022128 | -0.000404 | 0.009275 | -0.023770 | 0.018667 | 0.027230 | 0.017135 | 25.846 | No |
| rs2943635 | 2 | 227077377 | T/C | -0.068758 | 0.011697 | 0.048662 | 0.023499 | -0.001577 | 0.021390 | 0.000536 | 0.009139 | -0.000183 | 0.018057 | 0.002565 | 0.016636 | 34.554 | Yes |
| rs4731702 | 7 | 130433384 | T/C | 0.051245 | 0.010444 | -0.050303 | 0.021134 | 0.017568 | 0.019580 | -0.011729 | 0.008260 | 0.034734 | 0.016407 | -0.013117 | 0.015278 | 24.075 | No |
| rs4240624 | 8 | 9184231 | A/G | 0.105360 | 0.018439 | -0.064099 | 0.036454 | 0.060976 | 0.033916 | 0.007526 | 0.014487 | -0.017735 | 0.028271 | 0.009460 | 0.026373 | 32.650 | Yes |
| rs1801177 | 8 | 19805708 | A/G | -0.256929 | 0.038484 | 0.103647 | 0.078649 | -0.006103 | 0.070856 | 0.029301 | 0.030430 | -0.090924 | 0.060116 | 0.043974 | 0.054151 | 44.572 | Yes |
| rs13702 | 8 | 19824492 | C/T | 0.132776 | 0.011593 | -0.035480 | 0.023366 | 0.033538 | 0.022001 | 0.015283 | 0.009180 | -0.017678 | 0.018062 | 0.007369 | 0.017069 | 131.174 | Yes |
| rs72691630 | 8 | 144297787 | A/G | 0.069190 | 0.013658 | -0.065667 | 0.027853 | 0.006801 | 0.025859 | -0.003790 | 0.010741 | -0.002154 | 0.021470 | -0.004002 | 0.019997 | 25.663 | No |
| rs7024300 | 9 | 107589567 | T/C | 0.146815 | 0.030774 | 0.000041 | 0.063162 | -0.067286 | 0.060584 | -0.003186 | 0.024541 | 0.050572 | 0.048542 | -0.056574 | 0.045957 | 22.760 | No |
| rs3890182 | 9 | 107647655 | A/G | -0.099222 | 0.015690 | -0.015779 | 0.032053 | 0.048271 | 0.029791 | 0.004933 | 0.012435 | -0.005082 | 0.024925 | -0.013740 | 0.023245 | 39.992 | Yes |
| rs2692825 | 10 | 7254272 | A/G | 0.054902 | 0.011104 | -0.082733 | 0.022384 | -0.013632 | 0.020269 | 0.003809 | 0.008625 | 0.009839 | 0.017250 | -0.024621 | 0.015776 | 24.447 | No |
| rs10838687 | 11 | 47312892 | G/T | 0.062381 | 0.012892 | -0.023862 | 0.026340 | 0.001631 | 0.024374 | 0.001990 | 0.010224 | 0.011442 | 0.020267 | 0.013607 | 0.018830 | 23.413 | No |
| rs174535 | 11 | 61551356 | C/T | -0.067173 | 0.010906 | -0.004843 | 0.021940 | 0.010972 | 0.020412 | -0.027013 | 0.008654 | 0.004547 | 0.017063 | 0.017426 | 0.015897 | 37.937 | Yes |
| rs964184 | 11 | 116648917 | C/G | 0.107617 | 0.015283 | 0.024227 | 0.030779 | -0.003468 | 0.028778 | 0.010761 | 0.012110 | -0.012836 | 0.023899 | -0.003407 | 0.022355 | 49.584 | Yes |
| rs10773112 | 12 | 125338529 | T/C | 0.061032 | 0.011552 | -0.014909 | 0.023111 | -0.028098 | 0.021347 | 0.008648 | 0.009161 | -0.029272 | 0.017863 | 0.003633 | 0.016615 | 27.913 | No |
| rs35853021 | 15 | 58680643 | T/G | 0.109185 | 0.010785 | -0.031972 | 0.022055 | 0.046431 | 0.020785 | 0.012951 | 0.008566 | -0.037231 | 0.016987 | 0.009030 | 0.016063 | 102.491 | Yes |
| rs1800588 | 15 | 58723675 | T/C | 0.133179 | 0.012547 | 0.006470 | 0.025863 | -0.004677 | 0.024160 | -0.012106 | 0.009971 | -0.012159 | 0.020025 | 0.024362 | 0.018818 | 112.666 | Yes |
| rs62015780 | 16 | 6079213 | G/A | -0.095865 | 0.019617 | 0.128257 | 0.038823 | 0.046608 | 0.036670 | -0.008862 | 0.015480 | 0.019686 | 0.030103 | -0.004011 | 0.028633 | 23.881 | No |
| rs3764261 | 16 | 56993324 | A/C | 0.252993 | 0.011114 | 0.014434 | 0.022594 | -0.006773 | 0.021160 | -0.011752 | 0.008781 | 0.001211 | 0.017498 | 0.013399 | 0.016400 | 518.175 | Yes |
| rs5880 | 16 | 57015091 | C/G | -0.302936 | 0.022508 | 0.007362 | 0.045371 | 0.015937 | 0.042271 | 0.021076 | 0.017777 | 0.036228 | 0.035372 | -0.044048 | 0.033188 | 181.146 | Yes |
| rs255053 | 16 | 68020492 | A/G | 0.072556 | 0.013784 | -0.026841 | 0.027831 | -0.020397 | 0.025567 | -0.005142 | 0.010811 | -0.013809 | 0.021392 | 0.009184 | 0.019810 | 27.707 | No |
| rs72836561 | 17 | 41926126 | T/C | -0.201481 | 0.030400 | -0.017654 | 0.059675 | 0.044747 | 0.055711 | 0.030980 | 0.023831 | -0.046297 | 0.046392 | -0.017114 | 0.043806 | 43.926 | Yes |
| rs77960347 | 18 | 47109955 | G/A | 0.348165 | 0.046292 | -0.077525 | 0.096937 | 0.008900 | 0.089154 | -0.001540 | 0.036626 | -0.047739 | 0.074456 | 0.011227 | 0.068177 | 56.566 | Yes |
| rs2156552 | 18 | 47181668 | T/A | 0.090049 | 0.013627 | -0.018463 | 0.028135 | 0.027736 | 0.026517 | 0.005688 | 0.010785 | 0.003822 | 0.021791 | -0.019423 | 0.020648 | 43.667 | Yes |
| rs116843064 | 19 | 8429323 | A/G | 0.279099 | 0.038332 | 0.004085 | 0.082511 | -0.091282 | 0.076306 | -0.048660 | 0.030130 | 0.075199 | 0.063377 | 0.067239 | 0.058246 | 53.014 | Yes |
| rs429358 | 19 | 45411941 | C/T | -0.078043 | 0.014318 | 0.043644 | 0.029096 | -0.057728 | 0.027077 | 0.011841 | 0.011361 | -0.008165 | 0.022606 | -0.012433 | 0.021169 | 29.710 | No |
| rs7412 | 19 | 45412079 | T/C | 0.121307 | 0.018900 | -0.070293 | 0.039127 | -0.026686 | 0.036259 | 0.011803 | 0.015001 | -0.011806 | 0.030133 | 0.011279 | 0.028089 | 41.195 | Yes |
| rs35577563 | 19 | 45504349 | G/C | 0.056187 | 0.010854 | -0.025301 | 0.022143 | -0.000898 | 0.020600 | -0.022602 | 0.008576 | 0.010429 | 0.017124 | 0.011824 | 0.015920 | 26.797 | No |
| rs7679 | 20 | 44576502 | C/T | -0.078860 | 0.013247 | 0.018543 | 0.027105 | 0.000259 | 0.025388 | -0.011815 | 0.010554 | -0.045588 | 0.021012 | 0.054383 | 0.019778 | 35.439 | Yes |

**Table S422:** HDL cholesterol → Hourly income (33 SNPs, 19 at the stricter selection threshold)

| | | | | Exposure | | | | | | Outcome | | | | | | | |
|---|---|---|---|---|---|---|---|---|---|---|---|---|---|---|---|---|---|
| SNP | Chr | Position (bp) | EA/OA | $\hat{\gamma}_o$ | SE | $\hat{\gamma}_f$ | SE | $\hat{\gamma}_m$ | SE | $\hat{\beta}_o$ | SE | $\hat{\beta}_f$ | SE | $\hat{\beta}_m$ | SE | $F$ | Strict |
| rs9433752 | 1 | 101718276 | A/G | -0.068013 | 0.013555 | 0.092002 | 0.027486 | 0.028284 | 0.025624 | -0.021725 | 0.015651 | 0.003176 | 0.029016 | 0.052638 | 0.026594 | 25.176 | No |
| rs4846914 | 1 | 230295691 | A/G | 0.066701 | 0.010624 | 0.022374 | 0.021342 | -0.021225 | 0.020248 | 0.009732 | 0.012206 | 0.007449 | 0.022397 | -0.016498 | 0.020954 | 39.417 | Yes |
| rs7557067 | 2 | 21208211 | G/A | 0.074588 | 0.012325 | -0.052716 | 0.025192 | 0.025477 | 0.023669 | 0.020916 | 0.014169 | -0.019461 | 0.026391 | -0.014046 | 0.024439 | 36.624 | Yes |
| rs57655227 | 2 | 33703788 | T/C | -0.064548 | 0.013489 | 0.052310 | 0.027339 | 0.066222 | 0.025205 | 0.009888 | 0.015462 | 0.012402 | 0.028761 | -0.020926 | 0.026102 | 22.898 | No |
| rs12620992 | 2 | 46556761 | C/G | -0.051972 | 0.010962 | 0.049252 | 0.022268 | 0.037127 | 0.020276 | 0.005972 | 0.012627 | 0.013093 | 0.023490 | -0.026103 | 0.020934 | 22.478 | No |
| rs4971849 | 2 | 49642745 | G/C | 0.060168 | 0.011835 | -0.049751 | 0.024148 | -0.067179 | 0.022128 | -0.008199 | 0.013512 | 0.052633 | 0.025378 | -0.024080 | 0.022826 | 25.846 | No |
| rs2943635 | 2 | 227077377 | T/C | -0.068758 | 0.011697 | 0.048662 | 0.023499 | -0.001577 | 0.021390 | 0.022245 | 0.013396 | -0.023535 | 0.024684 | -0.019585 | 0.022212 | 34.554 | Yes |
| rs4731702 | 7 | 130433384 | T/C | 0.051245 | 0.010444 | -0.050303 | 0.021134 | 0.017568 | 0.019580 | -0.019403 | 0.011983 | 0.018465 | 0.022219 | 0.024196 | 0.020323 | 24.075 | No |
| rs4240624 | 8 | 9184231 | A/G | 0.105360 | 0.018439 | -0.064099 | 0.036454 | 0.060976 | 0.033916 | -0.042641 | 0.021015 | 0.129128 | 0.038587 | -0.056561 | 0.035119 | 32.650 | Yes |
| rs1801177 | 8 | 19805708 | A/G | -0.256929 | 0.038484 | 0.103647 | 0.078649 | -0.006103 | 0.070856 | 0.049743 | 0.043757 | -0.039541 | 0.082157 | -0.058475 | 0.072683 | 44.572 | Yes |
| rs13702 | 8 | 19824492 | C/T | 0.132776 | 0.011593 | -0.035480 | 0.023366 | 0.033538 | 0.022001 | -0.010798 | 0.013292 | 0.027320 | 0.024479 | -0.001110 | 0.022682 | 131.174 | Yes |
| rs72691630 | 8 | 144297787 | A/G | 0.069190 | 0.013658 | -0.065667 | 0.027853 | 0.006801 | 0.025859 | -0.034243 | 0.015729 | 0.040725 | 0.029068 | 0.022536 | 0.026411 | 25.663 | No |
| rs7024300 | 9 | 107589567 | T/C | 0.146815 | 0.030774 | 0.000041 | 0.063162 | -0.067286 | 0.060584 | 0.003422 | 0.035167 | 0.028437 | 0.065483 | -0.049058 | 0.061044 | 22.760 | No |
| rs3890182 | 9 | 107647655 | A/G | -0.099222 | 0.015690 | -0.015779 | 0.032053 | 0.048271 | 0.029791 | 0.039382 | 0.017982 | -0.055087 | 0.033893 | -0.021606 | 0.030953 | 39.992 | Yes |
| rs2692825 | 10 | 7254272 | A/G | 0.054902 | 0.011104 | -0.082733 | 0.022384 | -0.013632 | 0.020269 | -0.005935 | 0.012754 | 0.030315 | 0.023736 | -0.020103 | 0.021162 | 24.447 | No |
| rs10838687 | 11 | 47312892 | G/T | 0.062381 | 0.012892 | -0.023862 | 0.026340 | 0.001631 | 0.024374 | -0.001488 | 0.014757 | -0.018912 | 0.027368 | 0.028710 | 0.025014 | 23.413 | No |
| rs174535 | 11 | 61551356 | C/T | -0.067173 | 0.010906 | -0.004843 | 0.021940 | 0.010972 | 0.020412 | -0.012460 | 0.012535 | 0.006126 | 0.023175 | 0.022693 | 0.021211 | 37.937 | Yes |
| rs964184 | 11 | 116648917 | C/G | 0.107617 | 0.015283 | 0.024227 | 0.030779 | -0.003468 | 0.028778 | 0.011392 | 0.017567 | -0.011370 | 0.032307 | -0.008270 | 0.029746 | 49.584 | Yes |
| rs10773112 | 12 | 125338529 | T/C | 0.061032 | 0.011552 | -0.014909 | 0.023111 | -0.028098 | 0.021347 | 0.011141 | 0.013228 | 0.023075 | 0.024294 | -0.048364 | 0.022146 | 27.913 | No |
| rs35853021 | 15 | 58680643 | T/G | 0.109185 | 0.010785 | -0.031972 | 0.022055 | 0.046431 | 0.020785 | 0.001433 | 0.012419 | 0.024001 | 0.023050 | -0.029879 | 0.021397 | 102.491 | Yes |
| rs1800588 | 15 | 58723675 | T/C | 0.133179 | 0.012547 | 0.006470 | 0.025863 | -0.004677 | 0.024160 | -0.006258 | 0.014395 | 0.019069 | 0.027018 | -0.003423 | 0.024976 | 112.666 | Yes |
| rs62015780 | 16 | 6079213 | G/A | -0.095865 | 0.019617 | 0.128257 | 0.038823 | 0.046608 | 0.036670 | 0.009597 | 0.022536 | -0.036650 | 0.041098 | 0.024259 | 0.038425 | 23.881 | No |
| rs3764261 | 16 | 56993324 | A/C | 0.252993 | 0.011114 | 0.014434 | 0.022594 | -0.006773 | 0.021160 | -0.004668 | 0.012701 | 0.010216 | 0.023715 | 0.003171 | 0.021811 | 518.175 | Yes |
| rs5880 | 16 | 57015091 | C/G | -0.302936 | 0.022508 | 0.007362 | 0.045371 | 0.015937 | 0.042271 | -0.034585 | 0.025396 | 0.048610 | 0.047737 | 0.026943 | 0.043729 | 181.146 | Yes |
| rs255053 | 16 | 68020492 | A/G | 0.072556 | 0.013784 | -0.026841 | 0.027831 | -0.020397 | 0.025567 | 0.001723 | 0.015808 | -0.043218 | 0.029244 | 0.026978 | 0.026445 | 27.707 | No |
| rs72836561 | 17 | 41926126 | T/C | -0.201481 | 0.030400 | -0.017654 | 0.059675 | 0.044747 | 0.055711 | -0.033946 | 0.034496 | 0.135989 | 0.062370 | -0.060158 | 0.058271 | 43.926 | Yes |
| rs77960347 | 18 | 47109955 | G/A | 0.348165 | 0.046292 | -0.077525 | 0.096937 | 0.008900 | 0.089154 | -0.025479 | 0.053347 | -0.019678 | 0.100544 | 0.019955 | 0.091039 | 56.566 | Yes |
| rs2156552 | 18 | 47181668 | T/A | 0.090049 | 0.013627 | -0.018463 | 0.028135 | 0.027736 | 0.026517 | 0.011385 | 0.015612 | 0.000101 | 0.029603 | -0.031209 | 0.027541 | 43.667 | Yes |
| rs116843064 | 19 | 8429323 | A/G | 0.279099 | 0.038332 | 0.004085 | 0.082511 | -0.091282 | 0.076306 | 0.078248 | 0.044044 | -0.146504 | 0.086302 | 0.021027 | 0.078733 | 53.014 | Yes |
| rs429358 | 19 | 45411941 | C/T | -0.078043 | 0.014318 | 0.043644 | 0.029096 | -0.057728 | 0.027077 | 0.001000 | 0.016294 | -0.019335 | 0.030407 | 0.005667 | 0.027870 | 29.710 | No |
| rs7412 | 19 | 45412079 | T/C | 0.121307 | 0.018900 | -0.070293 | 0.039127 | -0.026686 | 0.036259 | 0.000699 | 0.021693 | -0.004992 | 0.040831 | -0.004046 | 0.037425 | 41.195 | Yes |
| rs35577563 | 19 | 45504349 | G/C | 0.056187 | 0.010854 | -0.025301 | 0.022143 | -0.000898 | 0.020600 | 0.007589 | 0.012476 | -0.048731 | 0.023202 | 0.027610 | 0.021209 | 26.797 | No |
| rs7679 | 20 | 44576502 | C/T | -0.078860 | 0.013247 | 0.018543 | 0.027105 | 0.000259 | 0.025388 | -0.014169 | 0.015307 | 0.041661 | 0.028519 | -0.014690 | 0.026423 | 35.439 | Yes |

**Table S423:** HDL cholesterol $\rightarrow$ Household income (33 SNPs, 19 at the stricter selection threshold)

| | | | | Exposure | | | | | | Outcome | | | | | | | |
|---|---|---|---|---|---|---|---|---|---|---|---|---|---|---|---|---|---|
| SNP | Chr | Position (bp) | EA/OA | $\hat{\gamma}_o$ | SE | $\hat{\gamma}_f$ | SE | $\hat{\gamma}_m$ | SE | $\hat{\beta}_o$ | SE | $\hat{\beta}_f$ | SE | $\hat{\beta}_m$ | SE | $F$ | Strict |
| rs9433752 | 1 | 101718276 | A/G | -0.068013 | 0.013555 | 0.092002 | 0.027486 | 0.028284 | 0.025624 | -0.010794 | 0.012743 | 0.003932 | 0.025376 | 0.029453 | 0.023478 | 25.176 | No |
| rs4846914 | 1 | 230295691 | A/G | 0.066701 | 0.010624 | 0.022374 | 0.021342 | -0.021225 | 0.020248 | 0.009714 | 0.009923 | 0.007625 | 0.019518 | -0.018893 | 0.018374 | 39.417 | Yes |
| rs7557067 | 2 | 21208211 | G/A | 0.074588 | 0.012325 | -0.052716 | 0.025192 | 0.025477 | 0.023669 | 0.004811 | 0.011514 | -0.026866 | 0.023025 | 0.023650 | 0.021517 | 36.624 | Yes |
| rs57655227 | 2 | 33703788 | T/C | -0.064548 | 0.013489 | 0.052310 | 0.027339 | 0.066222 | 0.025205 | -0.004608 | 0.012552 | 0.011142 | 0.024969 | 0.004533 | 0.022949 | 22.898 | No |
| rs12620992 | 2 | 46556761 | C/G | -0.051972 | 0.010962 | 0.049252 | 0.022268 | 0.037127 | 0.020276 | 0.000165 | 0.010259 | 0.015819 | 0.020409 | -0.014182 | 0.018457 | 22.478 | No |
| rs4971849 | 2 | 49642745 | G/C | 0.060168 | 0.011835 | -0.049751 | 0.024148 | -0.067179 | 0.022128 | 0.003765 | 0.011092 | 0.006221 | 0.022175 | -0.003879 | 0.020174 | 25.846 | No |
| rs2943635 | 2 | 227077377 | T/C | -0.068758 | 0.011697 | 0.048662 | 0.023499 | -0.001577 | 0.021390 | 0.011798 | 0.010947 | -0.019249 | 0.021544 | -0.005693 | 0.019615 | 34.554 | Yes |
| rs4731702 | 7 | 130433384 | T/C | 0.051245 | 0.010444 | -0.050303 | 0.021134 | 0.017568 | 0.019580 | -0.018754 | 0.009729 | 0.018253 | 0.019351 | 0.018690 | 0.017854 | 24.075 | No |
| rs4240624 | 8 | 9184231 | A/G | 0.105360 | 0.018439 | -0.064099 | 0.036454 | 0.060976 | 0.033916 | -0.007137 | 0.017116 | 0.036094 | 0.033502 | -0.024737 | 0.030894 | 32.650 | Yes |
| rs1801177 | 8 | 19805708 | A/G | -0.256929 | 0.038484 | 0.103647 | 0.078649 | -0.006103 | 0.070856 | 0.011738 | 0.035650 | -0.077687 | 0.070727 | 0.069677 | 0.064363 | 44.572 | Yes |
| rs13702 | 8 | 19824492 | C/T | 0.132776 | 0.011593 | -0.035480 | 0.023366 | 0.033538 | 0.022001 | -0.013040 | 0.010806 | 0.072771 | 0.021379 | -0.036332 | 0.020045 | 131.174 | Yes |
| rs72691630 | 8 | 144297787 | A/G | 0.069190 | 0.013658 | -0.065667 | 0.027853 | 0.006801 | 0.025859 | -0.002853 | 0.012745 | -0.020317 | 0.025401 | 0.025444 | 0.023440 | 25.663 | No |
| rs7024300 | 9 | 107589567 | T/C | 0.146815 | 0.030774 | 0.000041 | 0.063162 | -0.067286 | 0.060584 | -0.040590 | 0.028886 | 0.010713 | 0.057576 | 0.082188 | 0.054085 | 22.760 | No |
| rs3890182 | 9 | 107647655 | A/G | -0.099222 | 0.015690 | -0.015779 | 0.032053 | 0.048271 | 0.029791 | 0.001411 | 0.014732 | -0.024384 | 0.029594 | 0.025242 | 0.027443 | 39.992 | Yes |
| rs2692825 | 10 | 7254272 | A/G | 0.054902 | 0.011104 | -0.082733 | 0.022384 | -0.013632 | 0.020269 | -0.009115 | 0.010339 | -0.001065 | 0.020623 | 0.020378 | 0.018610 | 24.447 | No |
| rs10838687 | 11 | 47312892 | G/T | 0.062381 | 0.012892 | -0.023862 | 0.026340 | 0.001631 | 0.024374 | 0.000185 | 0.012024 | 0.008125 | 0.023878 | -0.007210 | 0.022024 | 23.413 | No |
| rs174535 | 11 | 61551356 | C/T | -0.067173 | 0.010906 | -0.004843 | 0.021940 | 0.010972 | 0.020412 | -0.004368 | 0.010212 | 0.039632 | 0.020132 | -0.026825 | 0.018624 | 37.937 | Yes |
| rs964184 | 11 | 116648917 | C/G | 0.107617 | 0.015283 | 0.024227 | 0.030779 | -0.003468 | 0.028778 | 0.031865 | 0.014289 | -0.054228 | 0.028413 | -0.005627 | 0.026437 | 49.584 | Yes |
| rs10773112 | 12 | 125338529 | T/C | 0.061032 | 0.011552 | -0.014909 | 0.023111 | -0.028098 | 0.021347 | -0.007600 | 0.010805 | 0.039089 | 0.021079 | -0.019491 | 0.019446 | 27.913 | No |
| rs35853021 | 15 | 58680643 | T/G | 0.109185 | 0.010785 | -0.031972 | 0.022055 | 0.046431 | 0.020785 | -0.001420 | 0.010103 | 0.007423 | 0.020127 | -0.007975 | 0.018884 | 102.491 | Yes |
| rs1800588 | 15 | 58723675 | T/C | 0.133179 | 0.012547 | 0.006470 | 0.025863 | -0.004677 | 0.024160 | -0.001750 | 0.011723 | -0.018151 | 0.023568 | 0.024670 | 0.022052 | 112.666 | Yes |
| rs62015780 | 16 | 6079213 | G/A | -0.095865 | 0.019617 | 0.128257 | 0.038823 | 0.046608 | 0.036670 | 0.000993 | 0.018302 | 0.022445 | 0.035850 | -0.022603 | 0.033715 | 23.881 | No |
| rs3764261 | 16 | 56993324 | A/C | 0.252993 | 0.011114 | 0.014434 | 0.022594 | -0.006773 | 0.021160 | 0.002873 | 0.010364 | 0.000563 | 0.020629 | 0.002538 | 0.019218 | 518.175 | Yes |
| rs5880 | 16 | 57015091 | C/G | -0.302936 | 0.022508 | 0.007362 | 0.045371 | 0.015937 | 0.042271 | 0.000050 | 0.020992 | 0.010423 | 0.042003 | -0.015187 | 0.038685 | 181.146 | Yes |
| rs255053 | 16 | 68020492 | A/G | 0.072556 | 0.013784 | -0.026841 | 0.027831 | -0.020397 | 0.025567 | 0.000578 | 0.012855 | -0.013120 | 0.025435 | -0.003947 | 0.023335 | 27.707 | No |
| rs72836561 | 17 | 41926126 | T/C | -0.201481 | 0.030400 | -0.017654 | 0.059675 | 0.044747 | 0.055711 | -0.016139 | 0.028052 | -0.012737 | 0.054778 | 0.067085 | 0.051186 | 43.926 | Yes |
| rs77960347 | 18 | 47109955 | G/A | 0.348165 | 0.046292 | -0.077525 | 0.096937 | 0.008900 | 0.089154 | -0.021885 | 0.043120 | 0.016301 | 0.087399 | 0.008603 | 0.079856 | 56.566 | Yes |
| rs2156552 | 18 | 47181668 | T/A | 0.090049 | 0.013627 | -0.018463 | 0.028135 | 0.027736 | 0.026517 | -0.001763 | 0.012660 | 0.025265 | 0.025610 | -0.024865 | 0.024120 | 43.667 | Yes |
| rs116843064 | 19 | 8429323 | A/G | 0.279099 | 0.038332 | 0.004085 | 0.082511 | -0.091282 | 0.076306 | 0.024309 | 0.035309 | 0.061725 | 0.074444 | -0.104127 | 0.068267 | 53.014 | Yes |
| rs429358 | 19 | 45411941 | C/T | -0.078043 | 0.014318 | 0.043644 | 0.029096 | -0.057728 | 0.027077 | -0.015704 | 0.013404 | 0.053963 | 0.026623 | -0.028530 | 0.024729 | 29.710 | No |
| rs7412 | 19 | 45412079 | T/C | 0.121307 | 0.018900 | -0.070293 | 0.039127 | -0.026686 | 0.036259 | 0.031431 | 0.017809 | -0.049895 | 0.035996 | -0.013040 | 0.033293 | 41.195 | Yes |
| rs35577563 | 19 | 45504349 | G/C | 0.056187 | 0.010854 | -0.025301 | 0.022143 | -0.000898 | 0.020600 | -0.003647 | 0.010163 | -0.029068 | 0.020269 | 0.033984 | 0.018732 | 26.797 | No |
| rs7679 | 20 | 44576502 | C/T | -0.078860 | 0.013247 | 0.018543 | 0.027105 | 0.000259 | 0.025388 | -0.016860 | 0.012467 | 0.032220 | 0.024768 | -0.003668 | 0.023208 | 35.439 | Yes |

**Table S424:** HDL cholesterol → Migraine (33 SNPs, 19 at the stricter selection threshold)

| | | | | Exposure | | | | | | Outcome | | | | | | | |
|---|---|---|---|---|---|---|---|---|---|---|---|---|---|---|---|---|---|
| SNP | Chr | Position (bp) | EA/OA | $\hat{\gamma}_o$ | SE | $\hat{\gamma}_f$ | SE | $\hat{\gamma}_m$ | SE | $\hat{\beta}_o$ | SE | $\hat{\beta}_f$ | SE | $\hat{\beta}_m$ | SE | $F$ | Strict |
| rs9433752 | 1 | 101718276 | A/G | -0.068013 | 0.013555 | 0.092002 | 0.027486 | 0.028284 | 0.025624 | 0.003693 | 0.004141 | -0.010772 | 0.008358 | 0.002090 | 0.007777 | 25.176 | No |
| rs4846914 | 1 | 230295691 | A/G | 0.066701 | 0.010624 | 0.022374 | 0.021342 | -0.021225 | 0.020248 | -0.002615 | 0.003236 | 0.002337 | 0.006466 | 0.001347 | 0.006102 | 39.417 | Yes |
| rs7557067 | 2 | 21208211 | G/A | 0.074588 | 0.012325 | -0.052716 | 0.025192 | 0.025477 | 0.023669 | -0.000336 | 0.003753 | 0.008419 | 0.007622 | -0.006487 | 0.007123 | 36.624 | Yes |
| rs57655227 | 2 | 33703788 | T/C | -0.064548 | 0.013489 | 0.052310 | 0.027339 | 0.066222 | 0.025205 | -0.003553 | 0.004097 | 0.000825 | 0.008261 | 0.003459 | 0.007626 | 22.898 | No |
| rs12620992 | 2 | 46556761 | C/G | -0.051972 | 0.010962 | 0.049252 | 0.022268 | 0.037127 | 0.020276 | -0.001543 | 0.003375 | -0.003156 | 0.006748 | 0.008933 | 0.006115 | 22.478 | No |
| rs4971849 | 2 | 49642745 | G/C | 0.060168 | 0.011835 | -0.049751 | 0.024148 | -0.067179 | 0.022128 | -0.001742 | 0.003636 | 0.003189 | 0.007386 | 0.001936 | 0.006732 | 25.846 | No |
| rs2943635 | 2 | 227077377 | T/C | -0.068758 | 0.011697 | 0.048662 | 0.023499 | -0.001577 | 0.021390 | 0.003827 | 0.003588 | -0.002967 | 0.007138 | -0.004974 | 0.006521 | 34.554 | Yes |
| rs4731702 | 7 | 130433384 | T/C | 0.051245 | 0.010444 | -0.050303 | 0.021134 | 0.017568 | 0.019580 | -0.000629 | 0.003176 | 0.002146 | 0.006407 | -0.001763 | 0.005927 | 24.075 | No |
| rs4240624 | 8 | 9184231 | A/G | 0.105360 | 0.018439 | -0.064099 | 0.036454 | 0.060976 | 0.033916 | -0.001278 | 0.005594 | 0.007536 | 0.011076 | -0.008486 | 0.010261 | 32.650 | Yes |
| rs1801177 | 8 | 19805708 | A/G | -0.256929 | 0.038484 | 0.103647 | 0.078649 | -0.006103 | 0.070856 | 0.004398 | 0.011661 | -0.005575 | 0.023373 | 0.001162 | 0.021131 | 44.572 | Yes |
| rs13702 | 8 | 19824492 | C/T | 0.132776 | 0.011593 | -0.035480 | 0.023366 | 0.033538 | 0.022001 | -0.000550 | 0.003524 | 0.000244 | 0.007086 | 0.000571 | 0.006656 | 131.174 | Yes |
| rs72691630 | 8 | 144297787 | A/G | 0.069190 | 0.013658 | -0.065667 | 0.027853 | 0.006801 | 0.025859 | 0.002371 | 0.004185 | 0.009135 | 0.008435 | -0.013817 | 0.007794 | 25.663 | No |
| rs7024300 | 9 | 107589567 | T/C | 0.146815 | 0.030774 | 0.000041 | 0.063162 | -0.067286 | 0.060584 | 0.003090 | 0.009400 | -0.024491 | 0.018837 | 0.015705 | 0.017788 | 22.760 | No |
| rs3890182 | 9 | 107647655 | A/G | -0.099222 | 0.015690 | -0.015779 | 0.032053 | 0.048271 | 0.029791 | 0.007742 | 0.004786 | -0.001645 | 0.009730 | -0.015119 | 0.009009 | 39.992 | Yes |
| rs2692825 | 10 | 7254272 | A/G | 0.054902 | 0.011104 | -0.082733 | 0.022384 | -0.013632 | 0.020269 | 0.000140 | 0.003400 | -0.005328 | 0.006812 | 0.005339 | 0.006172 | 24.447 | No |
| rs10838687 | 11 | 47312892 | G/T | 0.062381 | 0.012892 | -0.023862 | 0.026340 | 0.001631 | 0.024374 | 0.002993 | 0.003928 | -0.009550 | 0.007914 | 0.004787 | 0.007314 | 23.413 | No |
| rs174535 | 11 | 61551356 | C/T | -0.067173 | 0.010906 | -0.004843 | 0.021940 | 0.010972 | 0.020412 | 0.003069 | 0.003319 | -0.006041 | 0.006656 | -0.001798 | 0.006190 | 37.937 | Yes |
| rs964184 | 11 | 116648917 | C/G | 0.107617 | 0.015283 | 0.024227 | 0.030779 | -0.003468 | 0.028778 | 0.009779 | 0.004638 | -0.009239 | 0.009366 | -0.006815 | 0.008735 | 49.584 | Yes |
| rs10773112 | 12 | 125338529 | T/C | 0.061032 | 0.011552 | -0.014909 | 0.023111 | -0.028098 | 0.021347 | -0.000518 | 0.003513 | -0.013005 | 0.006995 | 0.013077 | 0.006472 | 27.913 | No |
| rs35853021 | 15 | 58680643 | T/G | 0.109185 | 0.010785 | -0.031972 | 0.022055 | 0.046431 | 0.020785 | 0.002198 | 0.003286 | 0.017515 | 0.006649 | -0.020743 | 0.006249 | 102.491 | Yes |
| rs1800588 | 15 | 58723675 | T/C | 0.133179 | 0.012547 | 0.006470 | 0.025863 | -0.004677 | 0.024160 | -0.003337 | 0.003831 | 0.003630 | 0.007788 | 0.001442 | 0.007290 | 112.666 | Yes |
| rs62015780 | 16 | 6079213 | G/A | -0.095865 | 0.019617 | 0.128257 | 0.038823 | 0.046608 | 0.036670 | -0.005487 | 0.005968 | -0.001327 | 0.011789 | 0.008585 | 0.011142 | 23.881 | No |
| rs3764261 | 16 | 56993324 | A/C | 0.252993 | 0.011114 | 0.014434 | 0.022594 | -0.006773 | 0.021160 | 0.000987 | 0.003387 | -0.000273 | 0.006843 | -0.003311 | 0.006386 | 518.175 | Yes |
| rs5880 | 16 | 57015091 | C/G | -0.302936 | 0.022508 | 0.007362 | 0.045371 | 0.015937 | 0.042271 | -0.006311 | 0.006810 | -0.013651 | 0.013829 | 0.025144 | 0.012842 | 181.146 | Yes |
| rs255053 | 16 | 68020492 | A/G | 0.072556 | 0.013784 | -0.026841 | 0.027831 | -0.020397 | 0.025567 | -0.004749 | 0.004211 | 0.025919 | 0.008394 | -0.013429 | 0.007721 | 27.707 | No |
| rs72836561 | 17 | 41926126 | T/C | -0.201481 | 0.030400 | -0.017654 | 0.059675 | 0.044747 | 0.055711 | -0.006526 | 0.009154 | 0.002264 | 0.018139 | 0.019992 | 0.017003 | 43.926 | Yes |
| rs77960347 | 18 | 47109955 | G/A | 0.348165 | 0.046292 | -0.077525 | 0.096937 | 0.008900 | 0.089154 | -0.004612 | 0.014031 | 0.081222 | 0.028586 | -0.066354 | 0.026283 | 56.566 | Yes |
| rs2156552 | 18 | 47181668 | T/A | 0.090049 | 0.013627 | -0.018463 | 0.028135 | 0.027736 | 0.026517 | 0.002280 | 0.004146 | 0.003083 | 0.008528 | -0.010651 | 0.008039 | 43.667 | Yes |
| rs116843064 | 19 | 8429323 | A/G | 0.279099 | 0.038332 | 0.004085 | 0.082511 | -0.091282 | 0.076306 | 0.001332 | 0.011510 | 0.017035 | 0.024454 | -0.014350 | 0.022438 | 53.014 | Yes |
| rs429358 | 19 | 45411941 | C/T | -0.078043 | 0.014318 | 0.043644 | 0.029096 | -0.057728 | 0.027077 | 0.001784 | 0.004362 | 0.006334 | 0.008860 | -0.012865 | 0.008221 | 29.710 | No |
| rs7412 | 19 | 45412079 | T/C | 0.121307 | 0.018900 | -0.070293 | 0.039127 | -0.026686 | 0.036259 | -0.006356 | 0.005756 | 0.022655 | 0.011716 | -0.007782 | 0.010905 | 41.195 | Yes |
| rs35577563 | 19 | 45504349 | G/C | 0.056187 | 0.010854 | -0.025301 | 0.022143 | -0.000898 | 0.020600 | -0.001380 | 0.003314 | 0.006892 | 0.006683 | -0.003491 | 0.006196 | 26.797 | No |
| rs7679 | 20 | 44576502 | C/T | -0.078860 | 0.013247 | 0.018543 | 0.027105 | 0.000259 | 0.025388 | 0.003447 | 0.004060 | -0.001065 | 0.008259 | -0.009013 | 0.007726 | 35.439 | Yes |

**Table S425:** HDL cholesterol $\rightarrow$ Morningness (33 SNPs, 19 at the stricter selection threshold)

| | | | | Exposure | | | | | | Outcome | | | | | | | |
|---|---|---|---|---|---|---|---|---|---|---|---|---|---|---|---|---|---|
| SNP | Chr | Position (bp) | EA/OA | $\hat{\gamma}_o$ | SE | $\hat{\gamma}_f$ | SE | $\hat{\gamma}_m$ | SE | $\hat{\beta}_o$ | SE | $\hat{\beta}_f$ | SE | $\hat{\beta}_m$ | SE | $F$ | Strict |
| rs9433752 | 1 | 101718276 | A/G | -0.068013 | 0.013555 | 0.092002 | 0.027486 | 0.028284 | 0.025624 | -0.003601 | 0.013010 | 0.005487 | 0.026329 | -0.001785 | 0.024454 | 25.176 | No |
| rs4846914 | 1 | 230295691 | A/G | 0.066701 | 0.010624 | 0.022374 | 0.021342 | -0.021225 | 0.020248 | -0.003458 | 0.010184 | 0.014915 | 0.020378 | -0.010855 | 0.019217 | 39.417 | Yes |
| rs7557067 | 2 | 21208211 | G/A | 0.074588 | 0.012325 | -0.052716 | 0.025192 | 0.025477 | 0.023669 | 0.000593 | 0.011791 | 0.018630 | 0.023961 | -0.020806 | 0.022429 | 36.624 | Yes |
| rs57655227 | 2 | 33703788 | T/C | -0.064548 | 0.013489 | 0.052310 | 0.027339 | 0.066222 | 0.025205 | -0.012595 | 0.012887 | 0.017699 | 0.026038 | 0.014919 | 0.024016 | 22.898 | No |
| rs12620992 | 2 | 46556761 | C/G | -0.051972 | 0.010962 | 0.049252 | 0.022268 | 0.037127 | 0.020276 | -0.007394 | 0.010592 | 0.004812 | 0.021277 | 0.001052 | 0.019294 | 22.478 | No |
| rs4971849 | 2 | 49642745 | G/C | 0.060168 | 0.011835 | -0.049751 | 0.024148 | -0.067179 | 0.022128 | 0.017953 | 0.011400 | -0.012446 | 0.023120 | -0.005694 | 0.021063 | 25.846 | No |
| rs2943635 | 2 | 227077377 | T/C | -0.068758 | 0.011697 | 0.048662 | 0.023499 | -0.001577 | 0.021390 | -0.000260 | 0.011266 | -0.004343 | 0.022475 | 0.016568 | 0.020503 | 34.554 | Yes |
| rs4731702 | 7 | 130433384 | T/C | 0.051245 | 0.010444 | -0.050303 | 0.021134 | 0.017568 | 0.019580 | -0.005309 | 0.009979 | -0.002587 | 0.020187 | 0.014750 | 0.018682 | 24.075 | No |
| rs4240624 | 8 | 9184231 | A/G | 0.105360 | 0.018439 | -0.064099 | 0.036454 | 0.060976 | 0.033916 | 0.009123 | 0.017590 | -0.026505 | 0.034803 | 0.009420 | 0.032237 | 32.650 | Yes |
| rs1801177 | 8 | 19805708 | A/G | -0.256929 | 0.038484 | 0.103647 | 0.078649 | -0.006103 | 0.070856 | 0.000267 | 0.036823 | 0.023918 | 0.073990 | -0.019926 | 0.066630 | 44.572 | Yes |
| rs13702 | 8 | 19824492 | C/T | 0.132776 | 0.011593 | -0.035480 | 0.023366 | 0.033538 | 0.022001 | 0.001113 | 0.011076 | 0.010237 | 0.022258 | -0.006414 | 0.020897 | 131.174 | Yes |
| rs72691630 | 8 | 144297787 | A/G | 0.069190 | 0.013658 | -0.065667 | 0.027853 | 0.006801 | 0.025859 | -0.021818 | 0.013149 | 0.029015 | 0.026596 | 0.018805 | 0.024572 | 25.663 | No |
| rs7024300 | 9 | 107589567 | T/C | 0.146815 | 0.030774 | 0.000041 | 0.063162 | -0.067286 | 0.060584 | -0.002979 | 0.029679 | 0.169764 | 0.059910 | -0.148449 | 0.056627 | 22.760 | No |
| rs3890182 | 9 | 107647655 | A/G | -0.099222 | 0.015690 | -0.015779 | 0.032053 | 0.048271 | 0.029791 | -0.007264 | 0.015065 | 0.022413 | 0.030711 | -0.012812 | 0.028452 | 39.992 | Yes |
| rs2692825 | 10 | 7254272 | A/G | 0.054902 | 0.011104 | -0.082733 | 0.022384 | -0.013632 | 0.020269 | 0.013206 | 0.010673 | -0.010385 | 0.021430 | -0.014422 | 0.019403 | 24.447 | No |
| rs10838687 | 11 | 47312892 | G/T | 0.062381 | 0.012892 | -0.023862 | 0.026340 | 0.001631 | 0.024374 | -0.034128 | 0.012358 | 0.007117 | 0.024927 | 0.036492 | 0.023063 | 23.413 | No |
| rs174535 | 11 | 61551356 | C/T | -0.067173 | 0.010906 | -0.004843 | 0.021940 | 0.010972 | 0.020412 | 0.003614 | 0.010453 | -0.018651 | 0.020974 | 0.000718 | 0.019464 | 37.937 | Yes |
| rs964184 | 11 | 116648917 | C/G | 0.107617 | 0.015283 | 0.024227 | 0.030779 | -0.003468 | 0.028778 | 0.001180 | 0.014608 | 0.034958 | 0.029425 | -0.032229 | 0.027428 | 49.584 | Yes |
| rs10773112 | 12 | 125338529 | T/C | 0.061032 | 0.011552 | -0.014909 | 0.023111 | -0.028098 | 0.021347 | -0.018323 | 0.011065 | -0.006982 | 0.021985 | 0.042199 | 0.020344 | 27.913 | No |
| rs35853021 | 15 | 58680643 | T/G | 0.109185 | 0.010785 | -0.031972 | 0.022055 | 0.046431 | 0.020785 | -0.004501 | 0.010360 | -0.014201 | 0.020984 | 0.017425 | 0.019710 | 102.491 | Yes |
| rs1800588 | 15 | 58723675 | T/C | 0.133179 | 0.012547 | 0.006470 | 0.025863 | -0.004677 | 0.024160 | -0.001088 | 0.012054 | -0.000382 | 0.024592 | -0.001990 | 0.022997 | 112.666 | Yes |
| rs62015780 | 16 | 6079213 | G/A | -0.095865 | 0.019617 | 0.128257 | 0.038823 | 0.046608 | 0.036670 | -0.001333 | 0.018807 | -0.008892 | 0.037256 | 0.011730 | 0.035174 | 23.881 | No |
| rs3764261 | 16 | 56993324 | A/C | 0.252993 | 0.011114 | 0.014434 | 0.022594 | -0.006773 | 0.021160 | -0.003481 | 0.010637 | -0.007515 | 0.021562 | 0.016727 | 0.020101 | 518.175 | Yes |
| rs5880 | 16 | 57015091 | C/G | -0.302936 | 0.022508 | 0.007362 | 0.045371 | 0.015937 | 0.042271 | -0.026586 | 0.021506 | 0.077267 | 0.043585 | -0.014792 | 0.040457 | 181.146 | Yes |
| rs255053 | 16 | 68020492 | A/G | 0.072556 | 0.013784 | -0.026841 | 0.027831 | -0.020397 | 0.025567 | -0.012279 | 0.013239 | -0.009053 | 0.026482 | 0.014905 | 0.024304 | 27.707 | No |
| rs72836561 | 17 | 41926126 | T/C | -0.201481 | 0.030400 | -0.017654 | 0.059675 | 0.044747 | 0.055711 | 0.054052 | 0.028719 | -0.015203 | 0.057013 | -0.084840 | 0.053453 | 43.926 | Yes |
| rs77960347 | 18 | 47109955 | G/A | 0.348165 | 0.046292 | -0.077525 | 0.096937 | 0.008900 | 0.089154 | -0.020445 | 0.044227 | -0.030439 | 0.090960 | 0.058203 | 0.083740 | 56.566 | Yes |
| rs2156552 | 18 | 47181668 | T/A | 0.090049 | 0.013627 | -0.018463 | 0.028135 | 0.027736 | 0.026517 | 0.009177 | 0.013026 | 0.032093 | 0.026778 | -0.044073 | 0.025234 | 43.667 | Yes |
| rs116843064 | 19 | 8429323 | A/G | 0.279099 | 0.038332 | 0.004085 | 0.082511 | -0.091282 | 0.076306 | -0.011732 | 0.036257 | 0.017964 | 0.077576 | -0.006276 | 0.071260 | 53.014 | Yes |
| rs429358 | 19 | 45411941 | C/T | -0.078043 | 0.014318 | 0.043644 | 0.029096 | -0.057728 | 0.027077 | 0.027011 | 0.013712 | -0.009768 | 0.027806 | -0.017490 | 0.025864 | 29.710 | No |
| rs7412 | 19 | 45412079 | T/C | 0.121307 | 0.018900 | -0.070293 | 0.039127 | -0.026686 | 0.036259 | -0.014563 | 0.018123 | 0.015403 | 0.037111 | -0.003044 | 0.034448 | 41.195 | Yes |
| rs35577563 | 19 | 45504349 | G/C | 0.056187 | 0.010854 | -0.025301 | 0.022143 | -0.000898 | 0.020600 | 0.015962 | 0.010418 | -0.012878 | 0.021097 | -0.017574 | 0.019560 | 26.797 | No |
| rs7679 | 20 | 44576502 | C/T | -0.078860 | 0.013247 | 0.018543 | 0.027105 | 0.000259 | 0.025388 | 0.003229 | 0.012771 | 0.012218 | 0.025945 | -0.014956 | 0.024292 | 35.439 | Yes |

**Table S426:** HDL cholesterol $\rightarrow$ Myopia (33 SNPs, 19 at the stricter selection threshold)

| | | | | Exposure | | | | | | Outcome | | | | | | | |
|---|---|---|---|---|---|---|---|---|---|---|---|---|---|---|---|---|---|
| SNP | Chr | Position (bp) | EA/OA | $\hat{\gamma}_o$ | SE | $\hat{\gamma}_f$ | SE | $\hat{\gamma}_m$ | SE | $\hat{\beta}_o$ | SE | $\hat{\beta}_f$ | SE | $\hat{\beta}_m$ | SE | $F$ | Strict |
| rs9433752 | 1 | 101718276 | A/G | -0.068013 | 0.013555 | 0.092002 | 0.027486 | 0.028284 | 0.025624 | 0.001253 | 0.009696 | 0.005031 | 0.017283 | -0.002490 | 0.015727 | 25.176 | No |
| rs4846914 | 1 | 230295691 | A/G | 0.066701 | 0.010624 | 0.022374 | 0.021342 | -0.021225 | 0.020248 | 0.004463 | 0.007599 | -0.002093 | 0.013260 | -0.006079 | 0.012373 | 39.417 | Yes |
| rs7557067 | 2 | 21208211 | G/A | 0.074588 | 0.012325 | -0.052716 | 0.025192 | 0.025477 | 0.023669 | 0.000016 | 0.008713 | -0.008908 | 0.015516 | 0.006635 | 0.014279 | 36.624 | Yes |
| rs57655227 | 2 | 33703788 | T/C | -0.064548 | 0.013489 | 0.052310 | 0.027339 | 0.066222 | 0.025205 | 0.019206 | 0.009504 | -0.019922 | 0.017203 | -0.012779 | 0.015487 | 22.898 | No |
| rs12620992 | 2 | 46556761 | C/G | -0.051972 | 0.010962 | 0.049252 | 0.022268 | 0.037127 | 0.020276 | 0.009263 | 0.007920 | 0.009965 | 0.014063 | -0.029533 | 0.012441 | 22.478 | No |
| rs4971849 | 2 | 49642745 | G/C | 0.060168 | 0.011835 | -0.049751 | 0.024148 | -0.067179 | 0.022128 | 0.002589 | 0.008441 | 0.000050 | 0.015124 | -0.002181 | 0.013553 | 25.846 | No |
| rs2943635 | 2 | 227077377 | T/C | -0.068758 | 0.011697 | 0.048662 | 0.023499 | -0.001577 | 0.021390 | -0.003264 | 0.008348 | 0.034609 | 0.014652 | -0.023160 | 0.013134 | 34.554 | Yes |
| rs4731702 | 7 | 130433384 | T/C | 0.051245 | 0.010444 | -0.050303 | 0.021134 | 0.017568 | 0.019580 | -0.000121 | 0.007398 | -0.013050 | 0.013249 | 0.017878 | 0.011992 | 24.075 | No |
| rs4240624 | 8 | 9184231 | A/G | 0.105360 | 0.018439 | -0.064099 | 0.036454 | 0.060976 | 0.033916 | 0.037142 | 0.013024 | -0.033226 | 0.022775 | -0.031154 | 0.020799 | 32.650 | Yes |
| rs1801177 | 8 | 19805708 | A/G | -0.256929 | 0.038484 | 0.103647 | 0.078649 | -0.006103 | 0.070856 | -0.029619 | 0.026960 | 0.073008 | 0.047741 | -0.020531 | 0.041929 | 44.572 | Yes |
| rs13702 | 8 | 19824492 | C/T | 0.132776 | 0.011593 | -0.035480 | 0.023366 | 0.033538 | 0.022001 | 0.006465 | 0.008233 | -0.001689 | 0.014519 | -0.015549 | 0.013421 | 131.174 | Yes |
| rs72691630 | 8 | 144297787 | A/G | 0.069190 | 0.013658 | -0.065667 | 0.027853 | 0.006801 | 0.025859 | -0.004123 | 0.009777 | 0.023453 | 0.017459 | -0.009258 | 0.015761 | 25.663 | No |
| rs7024300 | 9 | 107589567 | T/C | 0.146815 | 0.030774 | 0.000041 | 0.063162 | -0.067286 | 0.060584 | -0.005009 | 0.021554 | -0.004380 | 0.038342 | 0.019150 | 0.036017 | 22.760 | No |
| rs3890182 | 9 | 107647655 | A/G | -0.099222 | 0.015690 | -0.015779 | 0.032053 | 0.048271 | 0.029791 | -0.010197 | 0.011109 | 0.031560 | 0.019895 | -0.006612 | 0.017917 | 39.992 | Yes |
| rs2692825 | 10 | 7254272 | A/G | 0.054902 | 0.011104 | -0.082733 | 0.022384 | -0.013632 | 0.020269 | -0.002208 | 0.007938 | 0.000724 | 0.014242 | -0.001379 | 0.012576 | 24.447 | No |
| rs10838687 | 11 | 47312892 | G/T | 0.062381 | 0.012892 | -0.023862 | 0.026340 | 0.001631 | 0.024374 | -0.004093 | 0.009115 | 0.019439 | 0.016511 | -0.002431 | 0.015067 | 23.413 | No |
| rs174535 | 11 | 61551356 | C/T | -0.067173 | 0.010906 | -0.004843 | 0.021940 | 0.010972 | 0.020412 | 0.013220 | 0.007743 | -0.007734 | 0.013673 | -0.005221 | 0.012483 | 37.937 | Yes |
| rs964184 | 11 | 116648917 | C/G | 0.107617 | 0.015283 | 0.024227 | 0.030779 | -0.003468 | 0.028778 | 0.006658 | 0.010910 | -0.032633 | 0.019138 | 0.009789 | 0.017621 | 49.584 | Yes |
| rs10773112 | 12 | 125338529 | T/C | 0.061032 | 0.011552 | -0.014909 | 0.023111 | -0.028098 | 0.021347 | 0.008221 | 0.008147 | -0.011650 | 0.014392 | -0.006023 | 0.013075 | 27.913 | No |
| rs35853021 | 15 | 58680643 | T/G | 0.109185 | 0.010785 | -0.031972 | 0.022055 | 0.046431 | 0.020785 | 0.001977 | 0.007676 | 0.003058 | 0.013855 | -0.009122 | 0.012802 | 102.491 | Yes |
| rs1800588 | 15 | 58723675 | T/C | 0.133179 | 0.012547 | 0.006470 | 0.025863 | -0.004677 | 0.024160 | 0.016610 | 0.008837 | -0.024988 | 0.015988 | -0.009778 | 0.014721 | 112.666 | Yes |
| rs62015780 | 16 | 6079213 | G/A | -0.095865 | 0.019617 | 0.128257 | 0.038823 | 0.046608 | 0.036670 | -0.029297 | 0.013672 | 0.022122 | 0.024216 | 0.035251 | 0.022276 | 23.881 | No |
| rs3764261 | 16 | 56993324 | A/C | 0.252993 | 0.011114 | 0.014434 | 0.022594 | -0.006773 | 0.021160 | 0.008629 | 0.007874 | -0.012461 | 0.014014 | -0.000607 | 0.012835 | 518.175 | Yes |
| rs5880 | 16 | 57015091 | C/G | -0.302936 | 0.022508 | 0.007362 | 0.045371 | 0.015937 | 0.042271 | -0.006476 | 0.015793 | 0.006103 | 0.028091 | -0.000260 | 0.025880 | 181.146 | Yes |
| rs255053 | 16 | 68020492 | A/G | 0.072556 | 0.013784 | -0.026841 | 0.027831 | -0.020397 | 0.025567 | 0.011702 | 0.009782 | -0.010027 | 0.017361 | 0.001222 | 0.015785 | 27.707 | No |
| rs72836561 | 17 | 41926126 | T/C | -0.201481 | 0.030400 | -0.017654 | 0.059675 | 0.044747 | 0.055711 | -0.010874 | 0.021492 | 0.011544 | 0.037453 | 0.011659 | 0.035184 | 43.926 | Yes |
| rs77960347 | 18 | 47109955 | G/A | 0.348165 | 0.046292 | -0.077525 | 0.096937 | 0.008900 | 0.089154 | -0.039227 | 0.032916 | 0.045312 | 0.061880 | 0.030119 | 0.057083 | 56.566 | Yes |
| rs2156552 | 18 | 47181668 | T/A | 0.090049 | 0.013627 | -0.018463 | 0.028135 | 0.027736 | 0.026517 | 0.015991 | 0.009692 | -0.019712 | 0.017232 | -0.003906 | 0.016207 | 43.667 | Yes |
| rs116843064 | 19 | 8429323 | A/G | 0.279099 | 0.038332 | 0.004085 | 0.082511 | -0.091282 | 0.076306 | 0.008319 | 0.028092 | -0.032717 | 0.051765 | 0.041497 | 0.046087 | 53.014 | Yes |
| rs429358 | 19 | 45411941 | C/T | -0.078043 | 0.014318 | 0.043644 | 0.029096 | -0.057728 | 0.027077 | -0.016079 | 0.010148 | 0.025637 | 0.018066 | -0.000850 | 0.016663 | 29.710 | No |
| rs7412 | 19 | 45412079 | T/C | 0.121307 | 0.018900 | -0.070293 | 0.039127 | -0.026686 | 0.036259 | -0.019932 | 0.013533 | 0.039360 | 0.023885 | 0.003435 | 0.021847 | 41.195 | Yes |
| rs35577563 | 19 | 45504349 | G/C | 0.056187 | 0.010854 | -0.025301 | 0.022143 | -0.000898 | 0.020600 | 0.004991 | 0.007665 | -0.001021 | 0.013779 | -0.009163 | 0.012617 | 26.797 | No |
| rs7679 | 20 | 44576502 | C/T | -0.078860 | 0.013247 | 0.018543 | 0.027105 | 0.000259 | 0.025388 | 0.007129 | 0.009549 | -0.010714 | 0.017123 | 0.008921 | 0.015651 | 35.439 | Yes |

**Table S427:** HDL cholesterol $\rightarrow$ Neuroticism (33 SNPs, 19 at the stricter selection threshold)

| | | | | Exposure | | | | | | Outcome | | | | | | | |
|---|---|---|---|---|---|---|---|---|---|---|---|---|---|---|---|---|---|
| SNP | Chr | Position (bp) | EA/OA | $\hat{\gamma}_o$ | SE | $\hat{\gamma}_f$ | SE | $\hat{\gamma}_m$ | SE | $\hat{\beta}_o$ | SE | $\hat{\beta}_f$ | SE | $\hat{\beta}_m$ | SE | $F$ | Strict |
| rs9433752 | 1 | 101718276 | A/G | -0.068013 | 0.013555 | 0.092002 | 0.027486 | 0.028284 | 0.025624 | -0.007634 | 0.014367 | -0.000263 | 0.028775 | 0.020279 | 0.026599 | 25.176 | No |
| rs4846914 | 1 | 230295691 | A/G | 0.066701 | 0.010624 | 0.022374 | 0.021342 | -0.021225 | 0.020248 | -0.005310 | 0.011223 | 0.005039 | 0.022175 | -0.004046 | 0.020926 | 39.417 | Yes |
| rs7557067 | 2 | 21208211 | G/A | 0.074588 | 0.012325 | -0.052716 | 0.025192 | 0.025477 | 0.023669 | -0.002312 | 0.013015 | 0.016431 | 0.026230 | -0.006655 | 0.024531 | 36.624 | Yes |
| rs57655227 | 2 | 33703788 | T/C | -0.064548 | 0.013489 | 0.052310 | 0.027339 | 0.066222 | 0.025205 | -0.020567 | 0.014236 | 0.005121 | 0.028509 | 0.037817 | 0.026218 | 22.898 | No |
| rs12620992 | 2 | 46556761 | C/G | -0.051972 | 0.010962 | 0.049252 | 0.022268 | 0.037127 | 0.020276 | 0.006141 | 0.011683 | 0.021465 | 0.023335 | -0.035241 | 0.021082 | 22.478 | No |
| rs4971849 | 2 | 49642745 | G/C | 0.060168 | 0.011835 | -0.049751 | 0.024148 | -0.067179 | 0.022128 | 0.002694 | 0.012546 | -0.042232 | 0.025204 | 0.036500 | 0.022993 | 25.846 | No |
| rs2943635 | 2 | 227077377 | T/C | -0.068758 | 0.011697 | 0.048662 | 0.023499 | -0.001577 | 0.021390 | -0.017784 | 0.012445 | 0.015132 | 0.024642 | 0.010418 | 0.022389 | 34.554 | Yes |
| rs4731702 | 7 | 130433384 | T/C | 0.051245 | 0.010444 | -0.050303 | 0.021134 | 0.017568 | 0.019580 | 0.011287 | 0.010999 | -0.028747 | 0.022026 | 0.003240 | 0.020313 | 24.075 | No |
| rs4240624 | 8 | 9184231 | A/G | 0.105360 | 0.018439 | -0.064099 | 0.036454 | 0.060976 | 0.033916 | 0.054603 | 0.019520 | -0.031805 | 0.038213 | -0.031458 | 0.035084 | 32.650 | Yes |
| rs1801177 | 8 | 19805708 | A/G | -0.256929 | 0.038484 | 0.103647 | 0.078649 | -0.006103 | 0.070856 | 0.042700 | 0.040222 | -0.093626 | 0.081217 | 0.042558 | 0.071428 | 44.572 | Yes |
| rs13702 | 8 | 19824492 | C/T | 0.132776 | 0.011593 | -0.035480 | 0.023366 | 0.033538 | 0.022001 | 0.012125 | 0.012188 | -0.005836 | 0.024371 | -0.014519 | 0.022773 | 131.174 | Yes |
| rs72691630 | 8 | 144297787 | A/G | 0.069190 | 0.013658 | -0.065667 | 0.027853 | 0.006801 | 0.025859 | 0.016291 | 0.014522 | 0.001236 | 0.029020 | -0.037256 | 0.026717 | 25.663 | No |
| rs7024300 | 9 | 107589567 | T/C | 0.146815 | 0.030774 | 0.000041 | 0.063162 | -0.067286 | 0.060584 | -0.008231 | 0.032735 | 0.029141 | 0.064596 | -0.027385 | 0.060207 | 22.760 | No |
| rs3890182 | 9 | 107647655 | A/G | -0.099222 | 0.015690 | -0.015779 | 0.032053 | 0.048271 | 0.029791 | -0.000144 | 0.016681 | 0.016612 | 0.033730 | -0.003232 | 0.031238 | 39.992 | Yes |
| rs2692825 | 10 | 7254272 | A/G | 0.054902 | 0.011104 | -0.082733 | 0.022384 | -0.013632 | 0.020269 | -0.001002 | 0.011743 | -0.005556 | 0.023419 | 0.005720 | 0.021151 | 24.447 | No |
| rs10838687 | 11 | 47312892 | G/T | 0.062381 | 0.012892 | -0.023862 | 0.026340 | 0.001631 | 0.024374 | -0.009386 | 0.013653 | -0.007611 | 0.027279 | 0.011646 | 0.025252 | 23.413 | No |
| rs174535 | 11 | 61551356 | C/T | -0.067173 | 0.010906 | -0.004843 | 0.021940 | 0.010972 | 0.020412 | 0.006110 | 0.011557 | 0.023652 | 0.022986 | -0.028550 | 0.021258 | 37.937 | Yes |
| rs964184 | 11 | 116648917 | C/G | 0.107617 | 0.015283 | 0.024227 | 0.030779 | -0.003468 | 0.028778 | -0.017065 | 0.016123 | -0.012337 | 0.032152 | 0.054184 | 0.029796 | 49.584 | Yes |
| rs10773112 | 12 | 125338529 | T/C | 0.061032 | 0.011552 | -0.014909 | 0.023111 | -0.028098 | 0.021347 | 0.006376 | 0.012218 | -0.014605 | 0.023942 | -0.000027 | 0.022124 | 27.913 | No |
| rs35853021 | 15 | 58680643 | T/G | 0.109185 | 0.010785 | -0.031972 | 0.022055 | 0.046431 | 0.020785 | 0.007411 | 0.011438 | -0.028314 | 0.022904 | 0.015992 | 0.021488 | 102.491 | Yes |
| rs1800588 | 15 | 58723675 | T/C | 0.133179 | 0.012547 | 0.006470 | 0.025863 | -0.004677 | 0.024160 | 0.000923 | 0.013300 | -0.010017 | 0.026714 | 0.008071 | 0.024867 | 112.666 | Yes |
| rs62015780 | 16 | 6079213 | G/A | -0.095865 | 0.019617 | 0.128257 | 0.038823 | 0.046608 | 0.036670 | 0.007623 | 0.020716 | 0.007725 | 0.040550 | -0.013234 | 0.038207 | 23.881 | No |
| rs3764261 | 16 | 56993324 | A/C | 0.252993 | 0.011114 | 0.014434 | 0.022594 | -0.006773 | 0.021160 | 0.032916 | 0.011706 | -0.026059 | 0.023391 | -0.042000 | 0.021789 | 518.175 | Yes |
| rs5880 | 16 | 57015091 | C/G | -0.302936 | 0.022508 | 0.007362 | 0.045371 | 0.015937 | 0.042271 | -0.002557 | 0.023680 | -0.057469 | 0.047299 | 0.065439 | 0.044009 | 181.146 | Yes |
| rs255053 | 16 | 68020492 | A/G | 0.072556 | 0.013784 | -0.026841 | 0.027831 | -0.020397 | 0.025567 | -0.007161 | 0.014594 | 0.015105 | 0.028821 | 0.014757 | 0.026341 | 27.707 | No |
| rs72836561 | 17 | 41926126 | T/C | -0.201481 | 0.030400 | -0.017654 | 0.059675 | 0.044747 | 0.055711 | -0.052301 | 0.031574 | 0.066497 | 0.062960 | 0.044449 | 0.058172 | 43.926 | Yes |
| rs77960347 | 18 | 47109955 | G/A | 0.348165 | 0.046292 | -0.077525 | 0.096937 | 0.008900 | 0.089154 | 0.027237 | 0.049298 | 0.026035 | 0.099550 | -0.058505 | 0.091171 | 56.566 | Yes |
| rs2156552 | 18 | 47181668 | T/A | 0.090049 | 0.013627 | -0.018463 | 0.028135 | 0.027736 | 0.026517 | -0.002652 | 0.014343 | 0.021055 | 0.029217 | -0.035289 | 0.027460 | 43.667 | Yes |
| rs116843064 | 19 | 8429323 | A/G | 0.279099 | 0.038332 | 0.004085 | 0.082511 | -0.091282 | 0.076306 | 0.045232 | 0.039754 | -0.027387 | 0.084332 | -0.073158 | 0.077522 | 53.014 | Yes |
| rs429358 | 19 | 45411941 | C/T | -0.078043 | 0.014318 | 0.043644 | 0.029096 | -0.057728 | 0.027077 | -0.015655 | 0.015096 | 0.047724 | 0.030362 | -0.022092 | 0.028250 | 29.710 | No |
| rs7412 | 19 | 45412079 | T/C | 0.121307 | 0.018900 | -0.070293 | 0.039127 | -0.026686 | 0.036259 | 0.030935 | 0.020081 | -0.009883 | 0.040678 | -0.023595 | 0.037664 | 41.195 | Yes |
| rs35577563 | 19 | 45504349 | G/C | 0.056187 | 0.010854 | -0.025301 | 0.022143 | -0.000898 | 0.020600 | 0.013025 | 0.011497 | 0.006049 | 0.023056 | -0.018813 | 0.021282 | 26.797 | No |
| rs7679 | 20 | 44576502 | C/T | -0.078860 | 0.013247 | 0.018543 | 0.027105 | 0.000259 | 0.025388 | -0.001056 | 0.014035 | 0.018680 | 0.028143 | 0.001318 | 0.026273 | 35.439 | Yes |

**Table S428:** HDL cholesterol $\rightarrow$ Non-HDL cholesterol (33 SNPs, 19 at the stricter selection threshold)

| | | | | Exposure | | | | | | Outcome | | | | | | | |
|---|---|---|---|---|---|---|---|---|---|---|---|---|---|---|---|---|---|
| SNP | Chr | Position (bp) | EA/OA | $\hat{\gamma}_o$ | SE | $\hat{\gamma}_f$ | SE | $\hat{\gamma}_m$ | SE | $\hat{\beta}_o$ | SE | $\hat{\beta}_f$ | SE | $\hat{\beta}_m$ | SE | $F$ | Strict |
| rs9433752 | 1 | 101718276 | A/G | -0.068013 | 0.013555 | 0.092002 | 0.027486 | 0.028284 | 0.025624 | -0.002855 | 0.013149 | 0.005621 | 0.026625 | -0.004531 | 0.024799 | 25.176 | No |
| rs4846914 | 1 | 230295691 | A/G | 0.066701 | 0.010624 | 0.022374 | 0.021342 | -0.021225 | 0.020248 | 0.005311 | 0.010293 | -0.013003 | 0.020665 | -0.015000 | 0.019556 | 39.417 | Yes |
| rs7557067 | 2 | 21208211 | G/A | 0.074588 | 0.012325 | -0.052716 | 0.025192 | 0.025477 | 0.023669 | -0.077123 | 0.011944 | -0.019199 | 0.024454 | 0.021642 | 0.022930 | 36.624 | Yes |
| rs57655227 | 2 | 33703788 | T/C | -0.064548 | 0.013489 | 0.052310 | 0.027339 | 0.066222 | 0.025205 | -0.002838 | 0.013048 | -0.001288 | 0.026429 | 0.001405 | 0.024398 | 22.898 | No |
| rs12620992 | 2 | 46556761 | C/G | -0.051972 | 0.010962 | 0.049252 | 0.022268 | 0.037127 | 0.020276 | 0.011844 | 0.010637 | -0.006004 | 0.021555 | -0.032094 | 0.019587 | 22.478 | No |
| rs4971849 | 2 | 49642745 | G/C | 0.060168 | 0.011835 | -0.049751 | 0.024148 | -0.067179 | 0.022128 | 0.015072 | 0.011482 | -0.010282 | 0.023419 | -0.028705 | 0.021465 | 25.846 | No |
| rs2943635 | 2 | 227077377 | T/C | -0.068758 | 0.011697 | 0.048662 | 0.023499 | -0.001577 | 0.021390 | -0.005100 | 0.011328 | 0.011901 | 0.022767 | 0.016159 | 0.020781 | 34.554 | Yes |
| rs4731702 | 7 | 130433384 | T/C | 0.051245 | 0.010444 | -0.050303 | 0.021134 | 0.017568 | 0.019580 | 0.001962 | 0.010108 | -0.035360 | 0.020499 | -0.002255 | 0.019004 | 24.075 | No |
| rs4240624 | 8 | 9184231 | A/G | 0.105360 | 0.018439 | -0.064099 | 0.036454 | 0.060976 | 0.033916 | 0.061338 | 0.017808 | 0.003974 | 0.035349 | -0.006520 | 0.032851 | 32.650 | Yes |
| rs1801177 | 8 | 19805708 | A/G | -0.256929 | 0.038484 | 0.103647 | 0.078649 | -0.006103 | 0.070856 | 0.059384 | 0.037229 | 0.078343 | 0.075263 | -0.099081 | 0.068153 | 44.572 | Yes |
| rs13702 | 8 | 19824492 | C/T | 0.132776 | 0.011593 | -0.035480 | 0.023366 | 0.033538 | 0.022001 | -0.041265 | 0.011208 | 0.021739 | 0.022685 | 0.009020 | 0.021352 | 131.174 | Yes |
| rs72691630 | 8 | 144297787 | A/G | 0.069190 | 0.013658 | -0.065667 | 0.027853 | 0.006801 | 0.025859 | 0.013300 | 0.013240 | -0.008865 | 0.026907 | -0.027081 | 0.024902 | 25.663 | No |
| rs7024300 | 9 | 107589567 | T/C | 0.146815 | 0.030774 | 0.000041 | 0.063162 | -0.067286 | 0.060584 | -0.013076 | 0.029906 | 0.022481 | 0.060877 | 0.040445 | 0.057588 | 22.760 | No |
| rs3890182 | 9 | 107647655 | A/G | -0.099222 | 0.015690 | -0.015779 | 0.032053 | 0.048271 | 0.029791 | -0.041969 | 0.015229 | 0.004103 | 0.031198 | 0.003925 | 0.028932 | 39.992 | Yes |
| rs2692825 | 10 | 7254272 | A/G | 0.054902 | 0.011104 | -0.082733 | 0.022384 | -0.013632 | 0.020269 | 0.023357 | 0.010734 | -0.009449 | 0.021691 | -0.027090 | 0.019679 | 24.447 | No |
| rs10838687 | 11 | 47312892 | G/T | 0.062381 | 0.012892 | -0.023862 | 0.026340 | 0.001631 | 0.024374 | -0.017849 | 0.012513 | 0.026552 | 0.025366 | 0.004521 | 0.023484 | 23.413 | No |
| rs174535 | 11 | 61551356 | C/T | -0.067173 | 0.010906 | -0.004843 | 0.021940 | 0.010972 | 0.020412 | -0.048767 | 0.010563 | -0.018356 | 0.021287 | 0.031691 | 0.019802 | 37.937 | Yes |
| rs964184 | 11 | 116648917 | C/G | 0.107617 | 0.015283 | 0.024227 | 0.030779 | -0.003468 | 0.028778 | -0.094852 | 0.014807 | -0.004406 | 0.029808 | -0.005546 | 0.027909 | 49.584 | Yes |
| rs10773112 | 12 | 125338529 | T/C | 0.061032 | 0.011552 | -0.014909 | 0.023111 | -0.028098 | 0.021347 | -0.011194 | 0.011187 | 0.028878 | 0.022338 | 0.008133 | 0.020685 | 27.913 | No |
| rs35853021 | 15 | 58680643 | T/G | 0.109185 | 0.010785 | -0.031972 | 0.022055 | 0.046431 | 0.020785 | 0.021535 | 0.010453 | 0.014204 | 0.021275 | -0.000698 | 0.020024 | 102.491 | Yes |
| rs1800588 | 15 | 58723675 | T/C | 0.133179 | 0.012547 | 0.006470 | 0.025863 | -0.004677 | 0.024160 | 0.032924 | 0.012180 | -0.029135 | 0.024961 | 0.026120 | 0.023348 | 112.666 | Yes |
| rs62015780 | 16 | 6079213 | G/A | -0.095865 | 0.019617 | 0.128257 | 0.038823 | 0.046608 | 0.036670 | -0.017420 | 0.018999 | -0.029800 | 0.037710 | 0.060412 | 0.035563 | 23.881 | No |
| rs3764261 | 16 | 56993324 | A/C | 0.252993 | 0.011114 | 0.014434 | 0.022594 | -0.006773 | 0.021160 | -0.033537 | 0.010750 | -0.018004 | 0.021848 | -0.003586 | 0.020479 | 518.175 | Yes |
| rs5880 | 16 | 57015091 | C/G | -0.302936 | 0.022508 | 0.007362 | 0.045371 | 0.015937 | 0.042271 | 0.034449 | 0.021752 | 0.014575 | 0.044074 | -0.017149 | 0.041030 | 181.146 | Yes |
| rs255053 | 16 | 68020492 | A/G | 0.072556 | 0.013784 | -0.026841 | 0.027831 | -0.020397 | 0.025567 | -0.001365 | 0.013338 | 0.038671 | 0.026802 | -0.032034 | 0.024671 | 27.707 | No |
| rs72836561 | 17 | 41926126 | T/C | -0.201481 | 0.030400 | -0.017654 | 0.059675 | 0.044747 | 0.055711 | -0.026802 | 0.029196 | -0.016628 | 0.057708 | 0.042906 | 0.053927 | 43.926 | Yes |
| rs77960347 | 18 | 47109955 | G/A | 0.348165 | 0.046292 | -0.077525 | 0.096937 | 0.008900 | 0.089154 | 0.027371 | 0.045007 | 0.162370 | 0.093498 | -0.016343 | 0.085678 | 56.566 | Yes |
| rs2156552 | 18 | 47181668 | T/A | 0.090049 | 0.013627 | -0.018463 | 0.028135 | 0.027736 | 0.026517 | 0.045244 | 0.013200 | -0.009200 | 0.027184 | -0.030305 | 0.025626 | 43.667 | Yes |
| rs116843064 | 19 | 8429323 | A/G | 0.279099 | 0.038332 | 0.004085 | 0.082511 | -0.091282 | 0.076306 | 0.009614 | 0.036948 | 0.063264 | 0.079014 | -0.123956 | 0.072766 | 53.014 | Yes |
| rs429358 | 19 | 45411941 | C/T | -0.078043 | 0.014318 | 0.043644 | 0.029096 | -0.057728 | 0.027077 | 0.249871 | 0.013850 | 0.043345 | 0.028136 | -0.020927 | 0.026218 | 29.710 | No |
| rs7412 | 19 | 45412079 | T/C | 0.121307 | 0.018900 | -0.070293 | 0.039127 | -0.026686 | 0.036259 | -0.594515 | 0.018296 | -0.005659 | 0.037737 | -0.045700 | 0.034978 | 41.195 | Yes |
| rs35577563 | 19 | 45504349 | G/C | 0.056187 | 0.010854 | -0.025301 | 0.022143 | -0.000898 | 0.020600 | -0.002738 | 0.010519 | -0.008012 | 0.021451 | 0.003535 | 0.019918 | 26.797 | No |
| rs7679 | 20 | 44576502 | C/T | -0.078860 | 0.013247 | 0.018543 | 0.027105 | 0.000259 | 0.025388 | 0.027759 | 0.012869 | -0.003781 | 0.026257 | -0.009518 | 0.024646 | 35.439 | Yes |

**Table S429:** HDL cholesterol $\rightarrow$ Number of children (33 SNPs, 19 at the stricter selection threshold)

| | | | | Exposure | | | | | | Outcome | | | | | | | |
| --- | --- | --- | --- | --- | --- | --- | --- | --- | --- | --- | --- | --- | --- | --- | --- | --- | --- |
| SNP | Chr | Position (bp) | EA/OA | $\hat{\gamma}_o$ | SE | $\hat{\gamma}_f$ | SE | $\hat{\gamma}_m$ | SE | $\hat{\beta}_o$ | SE | $\hat{\beta}_f$ | SE | $\hat{\beta}_m$ | SE | $F$ | Strict |
| rs9433752 | 1 | 101718276 | A/G | -0.068013 | 0.013555 | 0.092002 | 0.027486 | 0.028284 | 0.025624 | 0.000989 | 0.012890 | 0.015393 | 0.026126 | -0.009436 | 0.024253 | 25.176 | No |
| rs4846914 | 1 | 230295691 | A/G | 0.066701 | 0.010624 | 0.022374 | 0.021342 | -0.021225 | 0.020248 | -0.000022 | 0.010088 | -0.012665 | 0.020201 | 0.000457 | 0.019051 | 39.417 | Yes |
| rs7557067 | 2 | 21208211 | G/A | 0.074588 | 0.012325 | -0.052716 | 0.025192 | 0.025477 | 0.023669 | -0.010132 | 0.011681 | 0.036013 | 0.023747 | -0.011301 | 0.022231 | 36.624 | Yes |
| rs57655227 | 2 | 33703788 | T/C | -0.064548 | 0.013489 | 0.052310 | 0.027339 | 0.066222 | 0.025205 | 0.011216 | 0.012757 | -0.014364 | 0.025813 | -0.007216 | 0.023816 | 22.898 | No |
| rs12620992 | 2 | 46556761 | C/G | -0.051972 | 0.010962 | 0.049252 | 0.022268 | 0.037127 | 0.020276 | 0.000414 | 0.010486 | 0.013560 | 0.021091 | -0.011023 | 0.019127 | 22.478 | No |
| rs4971849 | 2 | 49642745 | G/C | 0.060168 | 0.011835 | -0.049751 | 0.024148 | -0.067179 | 0.022128 | -0.018288 | 0.011289 | 0.000097 | 0.022928 | 0.037563 | 0.020899 | 25.846 | No |
| rs2943635 | 2 | 227077377 | T/C | -0.068758 | 0.011697 | 0.048662 | 0.023499 | -0.001577 | 0.021390 | 0.002930 | 0.011155 | 0.010885 | 0.022269 | 0.001138 | 0.020317 | 34.554 | Yes |
| rs4731702 | 7 | 130433384 | T/C | 0.051245 | 0.010444 | -0.050303 | 0.021134 | 0.017568 | 0.019580 | 0.003083 | 0.009883 | 0.011750 | 0.020012 | -0.016902 | 0.018528 | 24.075 | No |
| rs4240624 | 8 | 9184231 | A/G | 0.105360 | 0.018439 | -0.064099 | 0.036454 | 0.060976 | 0.033916 | 0.021261 | 0.017408 | -0.045129 | 0.034494 | -0.006225 | 0.031939 | 32.650 | Yes |
| rs1801177 | 8 | 19805708 | A/G | -0.256929 | 0.038484 | 0.103647 | 0.078649 | -0.006103 | 0.070856 | 0.009995 | 0.036450 | 0.012751 | 0.073289 | -0.022674 | 0.066002 | 44.572 | Yes |
| rs13702 | 8 | 19824492 | C/T | 0.132776 | 0.011593 | -0.035480 | 0.023366 | 0.033538 | 0.022001 | -0.000095 | 0.010964 | -0.004126 | 0.022068 | 0.002417 | 0.020721 | 131.174 | Yes |
| rs72691630 | 8 | 144297787 | A/G | 0.069190 | 0.013658 | -0.065667 | 0.027853 | 0.006801 | 0.025859 | 0.017596 | 0.013017 | -0.037512 | 0.026350 | 0.002620 | 0.024356 | 25.663 | No |
| rs7024300 | 9 | 107589567 | T/C | 0.146815 | 0.030774 | 0.000041 | 0.063162 | -0.067286 | 0.060584 | -0.033832 | 0.029380 | 0.041044 | 0.059355 | 0.034389 | 0.056101 | 22.760 | No |
| rs3890182 | 9 | 107647655 | A/G | -0.099222 | 0.015690 | -0.015779 | 0.032053 | 0.048271 | 0.029791 | -0.025629 | 0.014909 | 0.028358 | 0.030450 | 0.031358 | 0.028216 | 39.992 | Yes |
| rs2692825 | 10 | 7254272 | A/G | 0.054902 | 0.011104 | -0.082733 | 0.022384 | -0.013632 | 0.020269 | -0.002730 | 0.010561 | -0.015717 | 0.021239 | 0.017933 | 0.019238 | 24.447 | No |
| rs10838687 | 11 | 47312892 | G/T | 0.062381 | 0.012892 | -0.023862 | 0.026340 | 0.001631 | 0.024374 | -0.012227 | 0.012242 | 0.030474 | 0.024704 | -0.003769 | 0.022868 | 23.413 | No |
| rs174535 | 11 | 61551356 | C/T | -0.067173 | 0.010906 | -0.004843 | 0.021940 | 0.010972 | 0.020412 | -0.003794 | 0.010353 | 0.004569 | 0.020779 | -0.021849 | 0.019279 | 37.937 | Yes |
| rs964184 | 11 | 116648917 | C/G | 0.107617 | 0.015283 | 0.024227 | 0.030779 | -0.003468 | 0.028778 | 0.002150 | 0.014453 | 0.005821 | 0.029144 | -0.013353 | 0.027160 | 49.584 | Yes |
| rs10773112 | 12 | 125338529 | T/C | 0.061032 | 0.011552 | -0.014909 | 0.023111 | -0.028098 | 0.021347 | -0.014794 | 0.010963 | 0.007212 | 0.021809 | 0.021168 | 0.020181 | 27.913 | No |
| rs35853021 | 15 | 58680643 | T/G | 0.109185 | 0.010785 | -0.031972 | 0.022055 | 0.046431 | 0.020785 | -0.000685 | 0.010254 | -0.008471 | 0.020791 | 0.013679 | 0.019537 | 102.491 | Yes |
| rs1800588 | 15 | 58723675 | T/C | 0.133179 | 0.012547 | 0.006470 | 0.025863 | -0.004677 | 0.024160 | 0.009585 | 0.011928 | -0.026040 | 0.024374 | 0.001942 | 0.022797 | 112.666 | Yes |
| rs62015780 | 16 | 6079213 | G/A | -0.095865 | 0.019617 | 0.128257 | 0.038823 | 0.046608 | 0.036670 | 0.022132 | 0.018633 | -0.024602 | 0.036928 | -0.004546 | 0.034845 | 23.881 | No |
| rs3764261 | 16 | 56993324 | A/C | 0.252993 | 0.011114 | 0.014434 | 0.022594 | -0.006773 | 0.021160 | -0.005884 | 0.010538 | 0.032463 | 0.021374 | -0.016615 | 0.019924 | 518.175 | Yes |
| rs5880 | 16 | 57015091 | C/G | -0.302936 | 0.022508 | 0.007362 | 0.045371 | 0.015937 | 0.042271 | 0.005610 | 0.021288 | -0.002206 | 0.043195 | 0.007414 | 0.040097 | 181.146 | Yes |
| rs255053 | 16 | 68020492 | A/G | 0.072556 | 0.013784 | -0.026841 | 0.027831 | -0.020397 | 0.025567 | -0.021112 | 0.013102 | 0.028078 | 0.026232 | 0.008305 | 0.024085 | 27.707 | No |
| rs72836561 | 17 | 41926126 | T/C | -0.201481 | 0.030400 | -0.017654 | 0.059675 | 0.044747 | 0.055711 | 0.013585 | 0.028430 | -0.000680 | 0.056478 | -0.047806 | 0.052949 | 43.926 | Yes |
| rs77960347 | 18 | 47109955 | G/A | 0.348165 | 0.046292 | -0.077525 | 0.096937 | 0.008900 | 0.089154 | -0.009343 | 0.043791 | -0.053203 | 0.090309 | 0.038631 | 0.083130 | 56.566 | Yes |
| rs2156552 | 18 | 47181668 | T/A | 0.090049 | 0.013627 | -0.018463 | 0.028135 | 0.027736 | 0.026517 | 0.002779 | 0.012908 | 0.019368 | 0.026563 | -0.023881 | 0.025032 | 43.667 | Yes |
| rs116843064 | 19 | 8429323 | A/G | 0.279099 | 0.038332 | 0.004085 | 0.082511 | -0.091282 | 0.076306 | 0.010861 | 0.035885 | 0.160435 | 0.076837 | -0.195255 | 0.070584 | 53.014 | Yes |
| rs429358 | 19 | 45411941 | C/T | -0.078043 | 0.014318 | 0.043644 | 0.029096 | -0.057728 | 0.027077 | -0.005457 | 0.013578 | -0.015545 | 0.027568 | 0.032727 | 0.025647 | 29.710 | No |
| rs7412 | 19 | 45412079 | T/C | 0.121307 | 0.018900 | -0.070293 | 0.039127 | -0.026686 | 0.036259 | -0.000788 | 0.017957 | 0.016120 | 0.036777 | -0.012305 | 0.034151 | 41.195 | Yes |
| rs35577563 | 19 | 45504349 | G/C | 0.056187 | 0.010854 | -0.025301 | 0.022143 | -0.000898 | 0.020600 | -0.004303 | 0.010311 | 0.028236 | 0.020911 | -0.020527 | 0.019394 | 26.797 | No |
| rs7679 | 20 | 44576502 | C/T | -0.078860 | 0.013247 | 0.018543 | 0.027105 | 0.000259 | 0.025388 | -0.006444 | 0.012643 | 0.041444 | 0.025703 | -0.027115 | 0.024067 | 35.439 | Yes |

**Table S430:** HDL cholesterol $\rightarrow$ Self-rated health (33 SNPs, 19 at the stricter selection threshold)

| | | | | Exposure | | | | | | Outcome | | | | | | | |
|---|---|---|---|---|---|---|---|---|---|---|---|---|---|---|---|---|---|
| SNP | Chr | Position (bp) | EA/OA | $\hat{\gamma}_o$ | SE | $\hat{\gamma}_f$ | SE | $\hat{\gamma}_m$ | SE | $\hat{\beta}_o$ | SE | $\hat{\beta}_f$ | SE | $\hat{\beta}_m$ | SE | $F$ | Strict |
| rs9433752 | 1 | 101718276 | A/G | -0.068013 | 0.013555 | 0.092002 | 0.027486 | 0.028284 | 0.025624 | 0.001444 | 0.012949 | -0.017607 | 0.026189 | 0.018408 | 0.024334 | 25.176 | No |
| rs4846914 | 1 | 230295691 | A/G | 0.066701 | 0.010624 | 0.022374 | 0.021342 | -0.021225 | 0.020248 | -0.000271 | 0.010133 | 0.021595 | 0.020277 | -0.013971 | 0.019125 | 39.417 | Yes |
| rs7557067 | 2 | 21208211 | G/A | 0.074588 | 0.012325 | -0.052716 | 0.025192 | 0.025477 | 0.023669 | 0.003216 | 0.011736 | -0.005478 | 0.023831 | -0.003058 | 0.022303 | 36.624 | Yes |
| rs57655227 | 2 | 33703788 | T/C | -0.064548 | 0.013489 | 0.052310 | 0.027339 | 0.066222 | 0.025205 | -0.001233 | 0.012824 | -0.003659 | 0.025899 | 0.001208 | 0.023903 | 22.898 | No |
| rs12620992 | 2 | 46556761 | C/G | -0.051972 | 0.010962 | 0.049252 | 0.022268 | 0.037127 | 0.020276 | -0.013372 | 0.010515 | 0.008354 | 0.021133 | 0.023475 | 0.019173 | 22.478 | No |
| rs4971849 | 2 | 49642745 | G/C | 0.060168 | 0.011835 | -0.049751 | 0.024148 | -0.067179 | 0.022128 | 0.002410 | 0.011330 | -0.008010 | 0.022990 | 0.009327 | 0.020957 | 25.846 | No |
| rs2943635 | 2 | 227077377 | T/C | -0.068758 | 0.011697 | 0.048662 | 0.023499 | -0.001577 | 0.021390 | -0.029334 | 0.011190 | 0.007308 | 0.022329 | 0.040640 | 0.020383 | 34.554 | Yes |
| rs4731702 | 7 | 130433384 | T/C | 0.051245 | 0.010444 | -0.050303 | 0.021134 | 0.017568 | 0.019580 | -0.001141 | 0.009931 | -0.007508 | 0.020075 | 0.016213 | 0.018591 | 24.075 | No |
| rs4240624 | 8 | 9184231 | A/G | 0.105360 | 0.018439 | -0.064099 | 0.036454 | 0.060976 | 0.033916 | -0.032510 | 0.017498 | -0.017618 | 0.034662 | 0.079557 | 0.032144 | 32.650 | Yes |
| rs1801177 | 8 | 19805708 | A/G | -0.256929 | 0.038484 | 0.103647 | 0.078649 | -0.006103 | 0.070856 | -0.020304 | 0.036717 | 0.016079 | 0.073828 | 0.013815 | 0.066543 | 44.572 | Yes |
| rs13702 | 8 | 19824492 | C/T | 0.132776 | 0.011593 | -0.035480 | 0.023366 | 0.033538 | 0.022001 | -0.003402 | 0.011019 | -0.005577 | 0.022127 | 0.027875 | 0.020781 | 131.174 | Yes |
| rs72691630 | 8 | 144297787 | A/G | 0.069190 | 0.013658 | -0.065667 | 0.027853 | 0.006801 | 0.025859 | -0.001532 | 0.013073 | -0.054154 | 0.026460 | 0.060542 | 0.024466 | 25.663 | No |
| rs7024300 | 9 | 107589567 | T/C | 0.146815 | 0.030774 | 0.000041 | 0.063162 | -0.067286 | 0.060584 | -0.007197 | 0.029492 | 0.056350 | 0.059563 | -0.032026 | 0.056299 | 22.760 | No |
| rs3890182 | 9 | 107647655 | A/G | -0.099222 | 0.015690 | -0.015779 | 0.032053 | 0.048271 | 0.029791 | 0.011853 | 0.014985 | -0.026435 | 0.030517 | 0.009193 | 0.028291 | 39.992 | Yes |
| rs2692825 | 10 | 7254272 | A/G | 0.054902 | 0.011104 | -0.082733 | 0.022384 | -0.013632 | 0.020269 | 0.008226 | 0.010600 | -0.015071 | 0.021290 | -0.002830 | 0.019284 | 24.447 | No |
| rs10838687 | 11 | 47312892 | G/T | 0.062381 | 0.012892 | -0.023862 | 0.026340 | 0.001631 | 0.024374 | -0.001541 | 0.012305 | 0.052338 | 0.024791 | -0.039416 | 0.022941 | 23.413 | No |
| rs174535 | 11 | 61551356 | C/T | -0.067173 | 0.010906 | -0.004843 | 0.021940 | 0.010972 | 0.020412 | 0.009505 | 0.010404 | 0.005494 | 0.020848 | -0.014556 | 0.019348 | 37.937 | Yes |
| rs964184 | 11 | 116648917 | C/G | 0.107617 | 0.015283 | 0.024227 | 0.030779 | -0.003468 | 0.028778 | 0.003511 | 0.014532 | 0.024143 | 0.029233 | -0.013440 | 0.027252 | 49.584 | Yes |
| rs10773112 | 12 | 125338529 | T/C | 0.061032 | 0.011552 | -0.014909 | 0.023111 | -0.028098 | 0.021347 | 0.006408 | 0.011011 | 0.005134 | 0.021854 | -0.020381 | 0.020225 | 27.913 | No |
| rs35853021 | 15 | 58680643 | T/G | 0.109185 | 0.010785 | -0.031972 | 0.022055 | 0.046431 | 0.020785 | -0.008708 | 0.010305 | -0.003842 | 0.020867 | 0.021580 | 0.019615 | 102.491 | Yes |
| rs1800588 | 15 | 58723675 | T/C | 0.133179 | 0.012547 | 0.006470 | 0.025863 | -0.004677 | 0.024160 | -0.002641 | 0.011997 | -0.002378 | 0.024457 | 0.010213 | 0.022877 | 112.666 | Yes |
| rs62015780 | 16 | 6079213 | G/A | -0.095865 | 0.019617 | 0.128257 | 0.038823 | 0.046608 | 0.036670 | 0.026021 | 0.018709 | 0.009116 | 0.037064 | -0.057992 | 0.035015 | 23.881 | No |
| rs3764261 | 16 | 56993324 | A/C | 0.252993 | 0.011114 | 0.014434 | 0.022594 | -0.006773 | 0.021160 | 0.011231 | 0.010585 | -0.025128 | 0.021436 | 0.013792 | 0.019987 | 518.175 | Yes |
| rs5880 | 16 | 57015091 | C/G | -0.302936 | 0.022508 | 0.007362 | 0.045371 | 0.015937 | 0.042271 | -0.013884 | 0.021395 | -0.002841 | 0.043388 | 0.028699 | 0.040352 | 181.146 | Yes |
| rs255053 | 16 | 68020492 | A/G | 0.072556 | 0.013784 | -0.026841 | 0.027831 | -0.020397 | 0.025567 | 0.016382 | 0.013156 | -0.005947 | 0.026326 | -0.034576 | 0.024167 | 27.707 | No |
| rs72836561 | 17 | 41926126 | T/C | -0.201481 | 0.030400 | -0.017654 | 0.059675 | 0.044747 | 0.055711 | -0.042243 | 0.028573 | 0.037437 | 0.056833 | 0.040106 | 0.053225 | 43.926 | Yes |
| rs77960347 | 18 | 47109955 | G/A | 0.348165 | 0.046292 | -0.077525 | 0.096937 | 0.008900 | 0.089154 | -0.067021 | 0.044104 | 0.099040 | 0.090451 | 0.022551 | 0.083208 | 56.566 | Yes |
| rs2156552 | 18 | 47181668 | T/A | 0.090049 | 0.013627 | -0.018463 | 0.028135 | 0.027736 | 0.026517 | 0.015827 | 0.012974 | -0.011231 | 0.026638 | -0.019475 | 0.025108 | 43.667 | Yes |
| rs116843064 | 19 | 8429323 | A/G | 0.279099 | 0.038332 | 0.004085 | 0.082511 | -0.091282 | 0.076306 | 0.009152 | 0.036131 | -0.034336 | 0.077223 | 0.016645 | 0.070918 | 53.014 | Yes |
| rs429358 | 19 | 45411941 | C/T | -0.078043 | 0.014318 | 0.043644 | 0.029096 | -0.057728 | 0.027077 | 0.026807 | 0.013648 | -0.005413 | 0.027642 | -0.045605 | 0.025723 | 29.710 | No |
| rs7412 | 19 | 45412079 | T/C | 0.121307 | 0.018900 | -0.070293 | 0.039127 | -0.026686 | 0.036259 | 0.003163 | 0.018036 | -0.036307 | 0.036877 | 0.030277 | 0.034241 | 41.195 | Yes |
| rs35577563 | 19 | 45504349 | G/C | 0.056187 | 0.010854 | -0.025301 | 0.022143 | -0.000898 | 0.020600 | -0.005519 | 0.010364 | -0.015481 | 0.020980 | 0.021954 | 0.019451 | 26.797 | No |
| rs7679 | 20 | 44576502 | C/T | -0.078860 | 0.013247 | 0.018543 | 0.027105 | 0.000259 | 0.025388 | -0.005658 | 0.012713 | -0.001719 | 0.025822 | 0.005004 | 0.024176 | 35.439 | Yes |

**Table S431:** HDL cholesterol $\rightarrow$ Subjective well-being (33 SNPs, 19 at the stricter selection threshold)

| | | | | Exposure | | | | | | Outcome | | | | | | | |
|---|---|---|---|---|---|---|---|---|---|---|---|---|---|---|---|---|---|
| SNP | Chr | Position (bp) | EA/OA | $\hat{\gamma}_o$ | SE | $\hat{\gamma}_f$ | SE | $\hat{\gamma}_m$ | SE | $\hat{\beta}_o$ | SE | $\hat{\beta}_f$ | SE | $\hat{\beta}_m$ | SE | $F$ | Strict |
| rs9433752 | 1 | 101718276 | A/G | -0.068013 | 0.013555 | 0.092002 | 0.027486 | 0.028284 | 0.025624 | 0.028087 | 0.020893 | -0.043379 | 0.040981 | -0.006136 | 0.038636 | 25.176 | No |
| rs4846914 | 1 | 230295691 | A/G | 0.066701 | 0.010624 | 0.022374 | 0.021342 | -0.021225 | 0.020248 | 0.004852 | 0.016350 | 0.009725 | 0.032321 | -0.012531 | 0.030574 | 39.417 | Yes |
| rs7557067 | 2 | 21208211 | G/A | 0.074588 | 0.012325 | -0.052716 | 0.025192 | 0.025477 | 0.023669 | 0.030230 | 0.018808 | -0.065219 | 0.037803 | -0.003378 | 0.035723 | 36.624 | Yes |
| rs57655227 | 2 | 33703788 | T/C | -0.064548 | 0.013489 | 0.052310 | 0.027339 | 0.066222 | 0.025205 | -0.025346 | 0.020314 | 0.033917 | 0.041129 | 0.005729 | 0.037633 | 22.898 | No |
| rs12620992 | 2 | 46556761 | C/G | -0.051972 | 0.010962 | 0.049252 | 0.022268 | 0.037127 | 0.020276 | 0.009393 | 0.016870 | 0.025604 | 0.033493 | -0.033941 | 0.030500 | 22.478 | No |
| rs4971849 | 2 | 49642745 | G/C | 0.060168 | 0.011835 | -0.049751 | 0.024148 | -0.067179 | 0.022128 | 0.003037 | 0.018225 | 0.035209 | 0.036186 | -0.038336 | 0.033231 | 25.846 | No |
| rs2943635 | 2 | 227077377 | T/C | -0.068758 | 0.011697 | 0.048662 | 0.023499 | -0.001577 | 0.021390 | 0.014614 | 0.018025 | -0.060612 | 0.035074 | 0.016443 | 0.032295 | 34.554 | Yes |
| rs4731702 | 7 | 130433384 | T/C | 0.051245 | 0.010444 | -0.050303 | 0.021134 | 0.017568 | 0.019580 | -0.042484 | 0.015946 | 0.072909 | 0.031986 | 0.013721 | 0.029752 | 24.075 | No |
| rs4240624 | 8 | 9184231 | A/G | 0.105360 | 0.018439 | -0.064099 | 0.036454 | 0.060976 | 0.033916 | -0.030760 | 0.027525 | 0.018430 | 0.055221 | 0.026281 | 0.051460 | 32.650 | Yes |
| rs1801177 | 8 | 19805708 | A/G | -0.256929 | 0.038484 | 0.103647 | 0.078649 | -0.006103 | 0.070856 | -0.018913 | 0.059810 | 0.067012 | 0.121020 | -0.004119 | 0.110541 | 44.572 | Yes |
| rs13702 | 8 | 19824492 | C/T | 0.132776 | 0.011593 | -0.035480 | 0.023366 | 0.033538 | 0.022001 | -0.008561 | 0.017667 | 0.001322 | 0.035190 | 0.019925 | 0.033274 | 131.174 | Yes |
| rs72691630 | 8 | 144297787 | A/G | 0.069190 | 0.013658 | -0.065667 | 0.027853 | 0.006801 | 0.025859 | 0.008070 | 0.020958 | -0.114746 | 0.042051 | 0.086970 | 0.039305 | 25.663 | No |
| rs7024300 | 9 | 107589567 | T/C | 0.146815 | 0.030774 | 0.000041 | 0.063162 | -0.067286 | 0.060584 | 0.016362 | 0.047222 | -0.115869 | 0.092286 | 0.073501 | 0.089313 | 22.760 | No |
| rs3890182 | 9 | 107647655 | A/G | -0.099222 | 0.015690 | -0.015779 | 0.032053 | 0.048271 | 0.029791 | -0.010826 | 0.023894 | 0.037255 | 0.047100 | -0.018428 | 0.044137 | 39.992 | Yes |
| rs2692825 | 10 | 7254272 | A/G | 0.054902 | 0.011104 | -0.082733 | 0.022384 | -0.013632 | 0.020269 | -0.010517 | 0.017146 | -0.017537 | 0.033569 | 0.036873 | 0.030622 | 24.447 | No |
| rs10838687 | 11 | 47312892 | G/T | 0.062381 | 0.012892 | -0.023862 | 0.026340 | 0.001631 | 0.024374 | 0.034557 | 0.019751 | 0.000463 | 0.039415 | -0.071746 | 0.036863 | 23.413 | No |
| rs174535 | 11 | 61551356 | C/T | -0.067173 | 0.010906 | -0.004843 | 0.021940 | 0.010972 | 0.020412 | -0.015860 | 0.016615 | -0.010933 | 0.032850 | 0.036707 | 0.030785 | 37.937 | Yes |
| rs964184 | 11 | 116648917 | C/G | 0.107617 | 0.015283 | 0.024227 | 0.030779 | -0.003468 | 0.028778 | 0.003571 | 0.023483 | 0.035979 | 0.046484 | -0.039160 | 0.043442 | 49.584 | Yes |
| rs10773112 | 12 | 125338529 | T/C | 0.061032 | 0.011552 | -0.014909 | 0.023111 | -0.028098 | 0.021347 | -0.018438 | 0.017595 | 0.028917 | 0.034557 | 0.007369 | 0.032207 | 27.913 | No |
| rs35853021 | 15 | 58680643 | T/G | 0.109185 | 0.010785 | -0.031972 | 0.022055 | 0.046431 | 0.020785 | -0.023118 | 0.016617 | 0.024868 | 0.033964 | 0.019438 | 0.032222 | 102.491 | Yes |
| rs1800588 | 15 | 58723675 | T/C | 0.133179 | 0.012547 | 0.006470 | 0.025863 | -0.004677 | 0.024160 | 0.031271 | 0.019164 | 0.005100 | 0.038653 | -0.070313 | 0.036448 | 112.666 | Yes |
| rs62015780 | 16 | 6079213 | G/A | -0.095865 | 0.019617 | 0.128257 | 0.038823 | 0.046608 | 0.036670 | -0.020254 | 0.029657 | -0.024159 | 0.058711 | 0.038775 | 0.055332 | 23.881 | No |
| rs3764261 | 16 | 56993324 | A/C | 0.252993 | 0.011114 | 0.014434 | 0.022594 | -0.006773 | 0.021160 | 0.021355 | 0.017131 | 0.019704 | 0.034613 | -0.065135 | 0.032154 | 518.175 | Yes |
| rs5880 | 16 | 57015091 | C/G | -0.302936 | 0.022508 | 0.007362 | 0.045371 | 0.015937 | 0.042271 | -0.015488 | 0.034697 | 0.031812 | 0.070026 | -0.003358 | 0.065357 | 181.146 | Yes |
| rs255053 | 16 | 68020492 | A/G | 0.072556 | 0.013784 | -0.026841 | 0.027831 | -0.020397 | 0.025567 | -0.011842 | 0.021156 | -0.015933 | 0.042431 | 0.039277 | 0.039172 | 27.707 | No |
| rs72836561 | 17 | 41926126 | T/C | -0.201481 | 0.030400 | -0.017654 | 0.059675 | 0.044747 | 0.055711 | -0.019471 | 0.046038 | -0.053430 | 0.089888 | 0.038613 | 0.086594 | 43.926 | Yes |
| rs77960347 | 18 | 47109955 | G/A | 0.348165 | 0.046292 | -0.077525 | 0.096937 | 0.008900 | 0.089154 | -0.066690 | 0.070822 | 0.162670 | 0.146152 | -0.026636 | 0.135914 | 56.566 | Yes |
| rs2156552 | 18 | 47181668 | T/A | 0.090049 | 0.013627 | -0.018463 | 0.028135 | 0.027736 | 0.026517 | 0.003848 | 0.021192 | 0.011493 | 0.042422 | -0.002518 | 0.040551 | 43.667 | Yes |
| rs116843064 | 19 | 8429323 | A/G | 0.279099 | 0.038332 | 0.004085 | 0.082511 | -0.091282 | 0.076306 | -0.044869 | 0.058085 | 0.091009 | 0.123154 | -0.013373 | 0.108548 | 53.014 | Yes |
| rs429358 | 19 | 45411941 | C/T | -0.078043 | 0.014318 | 0.043644 | 0.029096 | -0.057728 | 0.027077 | 0.006536 | 0.021856 | -0.005386 | 0.043625 | 0.000440 | 0.041025 | 29.710 | No |
| rs7412 | 19 | 45412079 | T/C | 0.121307 | 0.018900 | -0.070293 | 0.039127 | -0.026686 | 0.036259 | -0.032035 | 0.029611 | 0.080980 | 0.059357 | -0.046375 | 0.056336 | 41.195 | Yes |
| rs35577563 | 19 | 45504349 | G/C | 0.056187 | 0.010854 | -0.025301 | 0.022143 | -0.000898 | 0.020600 | -0.002040 | 0.016543 | 0.060731 | 0.033373 | -0.064421 | 0.031320 | 26.797 | No |
| rs7679 | 20 | 44576502 | C/T | -0.078860 | 0.013247 | 0.018543 | 0.027105 | 0.000259 | 0.025388 | 0.012332 | 0.020507 | -0.005284 | 0.041354 | -0.027584 | 0.038485 | 35.439 | Yes |

**Table S432:** HDL cholesterol $\rightarrow$ Systolic blood pressure (33 SNPs, 19 at the stricter selection threshold)

| | | | | Exposure | | | | | | Outcome | | | | | | | |
|---|---|---|---|---|---|---|---|---|---|---|---|---|---|---|---|---|---|
| SNP | Chr | Position (bp) | EA/OA | $\hat{\gamma}_o$ | SE | $\hat{\gamma}_f$ | SE | $\hat{\gamma}_m$ | SE | $\hat{\beta}_o$ | SE | $\hat{\beta}_f$ | SE | $\hat{\beta}_m$ | SE | $F$ | Strict |
| rs9433752 | 1 | 101718276 | A/G | -0.068013 | 0.013555 | 0.092002 | 0.027486 | 0.028284 | 0.025624 | 0.000962 | 0.012944 | -0.005502 | 0.026324 | 0.008346 | 0.024475 | 25.176 | No |
| rs4846914 | 1 | 230295691 | A/G | 0.066701 | 0.010624 | 0.022374 | 0.021342 | -0.021225 | 0.020248 | -0.011663 | 0.010126 | 0.010499 | 0.020392 | 0.018178 | 0.019254 | 39.417 | Yes |
| rs7557067 | 2 | 21208211 | G/A | 0.074588 | 0.012325 | -0.052716 | 0.025192 | 0.025477 | 0.023669 | -0.006652 | 0.011731 | 0.013292 | 0.024026 | 0.011843 | 0.022528 | 36.624 | Yes |
| rs57655227 | 2 | 33703788 | T/C | -0.064548 | 0.013489 | 0.052310 | 0.027339 | 0.066222 | 0.025205 | 0.005949 | 0.012826 | 0.033282 | 0.026008 | -0.034700 | 0.024031 | 22.898 | No |
| rs12620992 | 2 | 46556761 | C/G | -0.051972 | 0.010962 | 0.049252 | 0.022268 | 0.037127 | 0.020276 | -0.013006 | 0.010472 | -0.004219 | 0.021252 | 0.015795 | 0.019308 | 22.478 | No |
| rs4971849 | 2 | 49642745 | G/C | 0.060168 | 0.011835 | -0.049751 | 0.024148 | -0.067179 | 0.022128 | -0.002592 | 0.011298 | -0.006604 | 0.023093 | 0.015712 | 0.021098 | 25.846 | No |
| rs2943635 | 2 | 227077377 | T/C | -0.068758 | 0.011697 | 0.048662 | 0.023499 | -0.001577 | 0.021390 | 0.017900 | 0.011153 | -0.010564 | 0.022420 | 0.000774 | 0.020502 | 34.554 | Yes |
| rs4731702 | 7 | 130433384 | T/C | 0.051245 | 0.010444 | -0.050303 | 0.021134 | 0.017568 | 0.019580 | -0.004611 | 0.009936 | -0.014314 | 0.020171 | -0.005106 | 0.018689 | 24.075 | No |
| rs4240624 | 8 | 9184231 | A/G | 0.105360 | 0.018439 | -0.064099 | 0.036454 | 0.060976 | 0.033916 | 0.020497 | 0.017477 | -0.077064 | 0.034787 | 0.022319 | 0.032300 | 32.650 | Yes |
| rs1801177 | 8 | 19805708 | A/G | -0.256929 | 0.038484 | 0.103647 | 0.078649 | -0.006103 | 0.070856 | 0.073666 | 0.036523 | -0.105511 | 0.073934 | -0.025428 | 0.066807 | 44.572 | Yes |
| rs13702 | 8 | 19824492 | C/T | 0.132776 | 0.011593 | -0.035480 | 0.023366 | 0.033538 | 0.022001 | -0.001090 | 0.011021 | 0.004583 | 0.022263 | -0.011987 | 0.020928 | 131.174 | Yes |
| rs72691630 | 8 | 144297787 | A/G | 0.069190 | 0.013658 | -0.065667 | 0.027853 | 0.006801 | 0.025859 | -0.002879 | 0.013042 | 0.006125 | 0.026538 | 0.004534 | 0.024551 | 25.663 | No |
| rs7024300 | 9 | 107589567 | T/C | 0.146815 | 0.030774 | 0.000041 | 0.063162 | -0.067286 | 0.060584 | 0.006387 | 0.029513 | -0.045816 | 0.059754 | -0.016927 | 0.056449 | 22.760 | No |
| rs3890182 | 9 | 107647655 | A/G | -0.099222 | 0.015690 | -0.015779 | 0.032053 | 0.048271 | 0.029791 | 0.011281 | 0.014971 | 0.012003 | 0.030678 | -0.022295 | 0.028448 | 39.992 | Yes |
| rs2692825 | 10 | 7254272 | A/G | 0.054902 | 0.011104 | -0.082733 | 0.022384 | -0.013632 | 0.020269 | 0.004214 | 0.010562 | 0.024461 | 0.021413 | -0.018468 | 0.019420 | 24.447 | No |
| rs10838687 | 11 | 47312892 | G/T | 0.062381 | 0.012892 | -0.023862 | 0.026340 | 0.001631 | 0.024374 | -0.019896 | 0.012289 | 0.013583 | 0.024921 | -0.023895 | 0.023076 | 23.413 | No |
| rs174535 | 11 | 61551356 | C/T | -0.067173 | 0.010906 | -0.004843 | 0.021940 | 0.010972 | 0.020412 | 0.002921 | 0.010393 | -0.008392 | 0.020970 | -0.000781 | 0.019488 | 37.937 | Yes |
| rs964184 | 11 | 116648917 | C/G | 0.107617 | 0.015283 | 0.024227 | 0.030779 | -0.003468 | 0.028778 | -0.013228 | 0.014558 | 0.012331 | 0.029453 | -0.000255 | 0.027511 | 49.584 | Yes |
| rs10773112 | 12 | 125338529 | T/C | 0.061032 | 0.011552 | -0.014909 | 0.023111 | -0.028098 | 0.021347 | -0.004755 | 0.011005 | 0.022016 | 0.022006 | -0.015254 | 0.020375 | 27.913 | No |
| rs35853021 | 15 | 58680643 | T/G | 0.109185 | 0.010785 | -0.031972 | 0.022055 | 0.046431 | 0.020785 | 0.010871 | 0.010293 | -0.002792 | 0.020966 | -0.011676 | 0.019714 | 102.491 | Yes |
| rs1800588 | 15 | 58723675 | T/C | 0.133179 | 0.012547 | 0.006470 | 0.025863 | -0.004677 | 0.024160 | -0.008564 | 0.011970 | 0.002694 | 0.024559 | 0.010578 | 0.022984 | 112.666 | Yes |
| rs62015780 | 16 | 6079213 | G/A | -0.095865 | 0.019617 | 0.128257 | 0.038823 | 0.046608 | 0.036670 | -0.003800 | 0.018667 | 0.012769 | 0.037297 | -0.014542 | 0.035229 | 23.881 | No |
| rs3764261 | 16 | 56993324 | A/C | 0.252993 | 0.011114 | 0.014434 | 0.022594 | -0.006773 | 0.021160 | -0.023092 | 0.010578 | 0.028279 | 0.021512 | 0.004422 | 0.020106 | 518.175 | Yes |
| rs5880 | 16 | 57015091 | C/G | -0.302936 | 0.022508 | 0.007362 | 0.045371 | 0.015937 | 0.042271 | 0.028440 | 0.021400 | -0.046667 | 0.043596 | -0.003838 | 0.040618 | 181.146 | Yes |
| rs255053 | 16 | 68020492 | A/G | 0.072556 | 0.013784 | -0.026841 | 0.027831 | -0.020397 | 0.025567 | 0.004574 | 0.013122 | 0.004220 | 0.026422 | -0.020071 | 0.024296 | 27.707 | No |
| rs72836561 | 17 | 41926126 | T/C | -0.201481 | 0.030400 | -0.017654 | 0.059675 | 0.044747 | 0.055711 | 0.028555 | 0.028551 | -0.040898 | 0.056916 | -0.016268 | 0.053474 | 43.926 | Yes |
| rs77960347 | 18 | 47109955 | G/A | 0.348165 | 0.046292 | -0.077525 | 0.096937 | 0.008900 | 0.089154 | -0.030667 | 0.044064 | 0.051657 | 0.090771 | -0.004377 | 0.083702 | 56.566 | Yes |
| rs2156552 | 18 | 47181668 | T/A | 0.090049 | 0.013627 | -0.018463 | 0.028135 | 0.027736 | 0.026517 | -0.011899 | 0.012979 | 0.005694 | 0.026772 | 0.014830 | 0.025241 | 43.667 | Yes |
| rs116843064 | 19 | 8429323 | A/G | 0.279099 | 0.038332 | 0.004085 | 0.082511 | -0.091282 | 0.076306 | 0.002006 | 0.036137 | -0.037833 | 0.077566 | -0.001934 | 0.071477 | 53.014 | Yes |
| rs429358 | 19 | 45411941 | C/T | -0.078043 | 0.014318 | 0.043644 | 0.029096 | -0.057728 | 0.027077 | 0.026674 | 0.013658 | -0.025957 | 0.027781 | -0.009336 | 0.025895 | 29.710 | No |
| rs7412 | 19 | 45412079 | T/C | 0.121307 | 0.018900 | -0.070293 | 0.039127 | -0.026686 | 0.036259 | -0.059082 | 0.017998 | 0.044997 | 0.037073 | 0.022942 | 0.034477 | 41.195 | Yes |
| rs35577563 | 19 | 45504349 | G/C | 0.056187 | 0.010854 | -0.025301 | 0.022143 | -0.000898 | 0.020600 | 0.003025 | 0.010350 | -0.006990 | 0.021075 | 0.013400 | 0.019565 | 26.797 | No |
| rs7679 | 20 | 44576502 | C/T | -0.078860 | 0.013247 | 0.018543 | 0.027105 | 0.000259 | 0.025388 | 0.013982 | 0.012684 | -0.024347 | 0.025940 | -0.006501 | 0.024298 | 35.439 | Yes |

### Height

**Table S433:** Height $\rightarrow$ Age at first birth (74 SNPs, 30 at the stricter selection threshold)

| | | | | Exposure | | | | | | Outcome | | | | | | | |
|---|---|---|---|---|---|---|---|---|---|---|---|---|---|---|---|---|---|
| SNP | Chr | Position (bp) | EA/OA | $\hat{\gamma}_o$ | SE | $\hat{\gamma}_f$ | SE | $\hat{\gamma}_m$ | SE | $\hat{\beta}_o$ | SE | $\hat{\beta}_f$ | SE | $\hat{\beta}_m$ | SE | $F$ | Strict |
| rs721651 | 1 | 41563329 | C/A | -0.060690 | 0.010260 | 0.021075 | 0.020269 | 0.009006 | 0.018653 | 0.008918 | 0.019130 | 0.015173 | 0.039504 | -0.032860 | 0.036034 | 34.990 | Yes |
| rs945748 | 1 | 103483514 | T/C | -0.043491 | 0.008968 | 0.032649 | 0.017922 | 0.007728 | 0.016822 | -0.014830 | 0.016635 | 0.006011 | 0.035598 | 0.008943 | 0.033060 | 23.518 | No |
| rs61806196 | 1 | 119439951 | T/C | -0.108824 | 0.023418 | 0.122363 | 0.044189 | 0.012165 | 0.042512 | -0.025837 | 0.042809 | 0.173139 | 0.087643 | -0.142664 | 0.082755 | 21.595 | No |
| rs60077625 | 1 | 172098794 | A/G | 0.042251 | 0.009131 | 0.001804 | 0.017959 | -0.006785 | 0.016514 | -0.011258 | 0.017317 | -0.014191 | 0.034830 | 0.025623 | 0.031600 | 21.411 | No |
| rs12048049 | 1 | 218597297 | G/C | 0.048280 | 0.009447 | 0.001287 | 0.018748 | -0.017350 | 0.017264 | 0.005593 | 0.017731 | 0.060378 | 0.037206 | -0.068053 | 0.033839 | 26.118 | No |
| rs6720580 | 2 | 25270433 | C/T | 0.048594 | 0.008610 | -0.012745 | 0.017340 | -0.013117 | 0.015801 | 0.017834 | 0.016228 | 0.028007 | 0.033814 | -0.047719 | 0.030833 | 31.854 | Yes |
| rs3791679 | 2 | 56096892 | G/A | -0.072348 | 0.009832 | 0.016294 | 0.019742 | -0.021444 | 0.018310 | -0.001114 | 0.018312 | 0.030383 | 0.039598 | -0.035313 | 0.036933 | 54.146 | Yes |
| rs114707893 | 2 | 97566051 | T/C | -0.136710 | 0.026858 | 0.077278 | 0.052821 | 0.043739 | 0.049385 | 0.035568 | 0.052325 | -0.144486 | 0.101997 | 0.049704 | 0.090524 | 25.909 | No |
| rs921968 | 2 | 219272294 | T/G | 0.041795 | 0.008377 | -0.035530 | 0.016719 | 0.006683 | 0.015546 | 0.006995 | 0.015500 | -0.017545 | 0.032940 | 0.016993 | 0.030506 | 24.893 | No |
| rs55733211 | 2 | 220177603 | A/G | -0.156139 | 0.029340 | 0.085349 | 0.058089 | 0.045943 | 0.054644 | -0.042194 | 0.053297 | 0.085084 | 0.120722 | -0.011103 | 0.109728 | 28.321 | No |
| rs34855814 | 2 | 239795107 | T/C | -0.039908 | 0.008320 | 0.040431 | 0.016253 | 0.024668 | 0.015312 | 0.018926 | 0.015416 | -0.068011 | 0.031845 | 0.034721 | 0.029917 | 23.008 | No |
| rs2012641 | 3 | 37945154 | T/C | 0.054520 | 0.011421 | -0.023254 | 0.022455 | -0.060421 | 0.020938 | -0.033197 | 0.021493 | 0.036429 | 0.044917 | 0.035872 | 0.041329 | 22.788 | No |
| rs2564923 | 3 | 53103262 | G/A | -0.042782 | 0.008706 | 0.009493 | 0.017220 | 0.007710 | 0.015770 | 0.007734 | 0.016507 | -0.042973 | 0.034419 | 0.010561 | 0.031259 | 24.148 | No |
| rs6764764 | 3 | 134331167 | T/C | -0.041979 | 0.008785 | 0.006804 | 0.017523 | 0.036372 | 0.016148 | -0.034836 | 0.016628 | 0.098210 | 0.034660 | -0.043644 | 0.031516 | 22.834 | No |
| rs1344672 | 3 | 141125705 | G/C | 0.059563 | 0.008262 | 0.014313 | 0.016500 | 0.033567 | 0.015636 | -0.007412 | 0.015395 | 0.048215 | 0.032372 | -0.011871 | 0.030626 | 51.974 | Yes |
| rs764129 | 3 | 185547917 | T/C | 0.045099 | 0.008705 | -0.031237 | 0.017467 | -0.001044 | 0.015884 | 0.005223 | 0.016518 | -0.012690 | 0.033672 | 0.006917 | 0.030468 | 26.841 | No |
| rs13103931 | 4 | 17892400 | G/T | -0.073771 | 0.012267 | -0.018240 | 0.024278 | -0.002452 | 0.022291 | -0.002774 | 0.022948 | -0.006069 | 0.047472 | -0.036068 | 0.043783 | 36.166 | Yes |
| rs17720753 | 4 | 145578667 | C/T | 0.053938 | 0.008346 | -0.001731 | 0.016435 | 0.000215 | 0.015435 | -0.007893 | 0.015425 | 0.028483 | 0.032578 | 0.009461 | 0.030388 | 41.767 | Yes |
| rs35568075 | 4 | 172998242 | G/A | -0.040303 | 0.008647 | 0.017321 | 0.017268 | 0.055976 | 0.015902 | -0.004291 | 0.016309 | 0.018512 | 0.034326 | -0.014905 | 0.031295 | 21.724 | No |
| rs3846512 | 5 | 55022038 | C/T | -0.045433 | 0.008757 | 0.016547 | 0.017284 | 0.009777 | 0.015852 | -0.038409 | 0.016589 | 0.026082 | 0.034175 | 0.030975 | 0.031155 | 26.917 | No |
| rs4916664 | 5 | 88306561 | T/C | -0.043319 | 0.008566 | 0.013542 | 0.016923 | 0.014648 | 0.015502 | 0.008754 | 0.016264 | 0.005595 | 0.033332 | -0.025020 | 0.030252 | 25.574 | No |
| rs74528835 | 5 | 122028219 | G/A | -0.097937 | 0.021368 | 0.043307 | 0.042596 | 0.118188 | 0.041032 | -0.068264 | 0.040389 | 0.197291 | 0.087787 | -0.063540 | 0.085605 | 21.007 | No |
| rs56083751 | 5 | 131664638 | A/T | 0.039877 | 0.008583 | -0.001561 | 0.016903 | -0.003583 | 0.015535 | 0.019249 | 0.016251 | 0.038621 | 0.033627 | -0.088165 | 0.030597 | 21.586 | No |
| rs888678 | 5 | 134409321 | A/G | -0.039791 | 0.008438 | 0.025467 | 0.016690 | 0.008320 | 0.015667 | 0.009538 | 0.015611 | -0.033695 | 0.032873 | 0.021140 | 0.030474 | 22.238 | No |
| rs12198986 | 6 | 7720059 | A/G | 0.050642 | 0.008236 | -0.015788 | 0.016384 | 0.010015 | 0.015301 | -0.011357 | 0.015232 | 0.036528 | 0.032002 | -0.010448 | 0.029704 | 37.808 | Yes |

**Table S433:** Height $\rightarrow$ Age at first birth (74 SNPs, 30 at the stricter selection threshold) (continued)

| | | | | Exposure | | | | | | Outcome | | | | | | | |
| --- | --- | --- | --- | --- | --- | --- | --- | --- | --- | --- | --- | --- | --- | --- | --- | --- | --- |
| SNP | Chr | Position (bp) | EA/OA | $\hat{\gamma}_o$ | SE | $\hat{\gamma}_f$ | SE | $\hat{\gamma}_m$ | SE | $\hat{\beta}_o$ | SE | $\hat{\beta}_f$ | SE | $\hat{\beta}_m$ | SE | $F$ | Strict |
| rs41271299 | 6 | 19839415 | T/C | 0.118654 | 0.018661 | 0.001657 | 0.036630 | 0.023292 | 0.034846 | -0.079236 | 0.035289 | 0.012987 | 0.074522 | 0.163827 | 0.069205 | 40.429 | Yes |
| rs7766641 | 6 | 26184102 | A/G | -0.060900 | 0.009435 | -0.030328 | 0.018715 | 0.025731 | 0.017390 | 0.020874 | 0.017295 | -0.072451 | 0.036595 | 0.048211 | 0.033898 | 41.663 | Yes |
| rs2736171 | 6 | 31595487 | G/A | -0.044327 | 0.008623 | 0.034145 | 0.017312 | -0.026108 | 0.016122 | 0.012183 | 0.015947 | -0.056361 | 0.034306 | 0.011160 | 0.031784 | 26.425 | No |
| rs34942621 | 6 | 33646861 | T/C | -0.064512 | 0.012255 | 0.038371 | 0.024579 | 0.055010 | 0.022921 | 0.028229 | 0.022592 | -0.039861 | 0.048370 | -0.014488 | 0.044869 | 27.711 | No |
| rs2797964 | 6 | 34185755 | T/C | -0.092294 | 0.014724 | 0.031515 | 0.029688 | -0.030223 | 0.027123 | 0.021726 | 0.027923 | 0.002389 | 0.060392 | -0.012245 | 0.054467 | 39.291 | Yes |
| rs9401883 | 6 | 126797111 | G/A | 0.040676 | 0.008526 | -0.012483 | 0.017064 | 0.030332 | 0.015634 | -0.004611 | 0.016103 | 0.071449 | 0.033598 | -0.045150 | 0.030800 | 22.761 | No |
| rs6570507 | 6 | 142679572 | A/G | -0.051327 | 0.009060 | -0.051904 | 0.017839 | 0.035117 | 0.016768 | -0.023258 | 0.016741 | -0.002536 | 0.034927 | 0.028598 | 0.032875 | 32.095 | Yes |
| rs798497 | 7 | 2795957 | G/A | -0.050050 | 0.008864 | -0.022422 | 0.017634 | -0.003661 | 0.016585 | 0.005109 | 0.016456 | 0.008510 | 0.034538 | -0.008438 | 0.032132 | 31.882 | Yes |
| rs520161 | 7 | 28210660 | C/T | -0.051040 | 0.009084 | 0.008804 | 0.018014 | -0.009387 | 0.016961 | 0.009601 | 0.016747 | -0.015749 | 0.035670 | 0.008034 | 0.033371 | 31.569 | Yes |
| rs42041 | 7 | 92246744 | G/C | 0.068559 | 0.009616 | -0.010878 | 0.018930 | 0.004470 | 0.017741 | 0.009402 | 0.017711 | -0.031600 | 0.037207 | 0.015629 | 0.034666 | 50.832 | Yes |
| rs12056672 | 8 | 57177012 | A/G | 0.055769 | 0.010036 | -0.027666 | 0.019981 | 0.011443 | 0.018384 | 0.011431 | 0.018816 | -0.026687 | 0.039367 | 0.008983 | 0.035902 | 30.879 | Yes |
| rs17212354 | 8 | 74097990 | C/T | -0.056936 | 0.012416 | 0.048250 | 0.024248 | 0.056857 | 0.022805 | 0.028463 | 0.023213 | 0.013716 | 0.048041 | -0.045553 | 0.045395 | 21.029 | No |
| rs6470764 | 8 | 130725665 | T/C | -0.053513 | 0.010193 | 0.007093 | 0.020210 | 0.000017 | 0.018917 | 0.001659 | 0.018790 | -0.005096 | 0.039728 | -0.003561 | 0.037313 | 27.562 | No |
| rs733254 | 8 | 135638632 | A/C | -0.046067 | 0.009118 | 0.014804 | 0.018248 | 0.024046 | 0.017110 | 0.000332 | 0.017019 | 0.030258 | 0.035700 | -0.014326 | 0.033143 | 25.526 | No |
| rs11144688 | 9 | 78542286 | A/G | -0.064769 | 0.012761 | 0.015153 | 0.024969 | 0.008357 | 0.023520 | 0.001576 | 0.023461 | 0.055372 | 0.048056 | -0.070673 | 0.045647 | 25.761 | No |
| rs2274692 | 9 | 98224360 | G/C | 0.050500 | 0.008903 | 0.012802 | 0.017848 | -0.029045 | 0.016300 | -0.002779 | 0.016795 | -0.021244 | 0.035582 | 0.022190 | 0.032387 | 32.174 | Yes |
| rs7856267 | 9 | 99131139 | C/T | 0.059198 | 0.010707 | -0.025504 | 0.020968 | 0.000653 | 0.019514 | 0.018305 | 0.020044 | 0.011885 | 0.040940 | -0.026671 | 0.037580 | 30.569 | Yes |
| rs12156470 | 9 | 119150166 | G/T | 0.048958 | 0.010494 | -0.072819 | 0.020528 | -0.007287 | 0.019177 | 0.036802 | 0.019947 | -0.010276 | 0.041691 | -0.058555 | 0.038489 | 21.765 | No |
| rs7466269 | 9 | 133464084 | G/A | -0.043940 | 0.008575 | -0.008515 | 0.017133 | 0.030863 | 0.016120 | -0.002601 | 0.015892 | -0.007014 | 0.033876 | 0.002857 | 0.031616 | 26.257 | No |
| rs7092536 | 10 | 81131332 | C/A | -0.043210 | 0.008685 | 0.026210 | 0.017191 | -0.004988 | 0.015697 | -0.013268 | 0.016230 | 0.026353 | 0.033794 | 0.003921 | 0.030589 | 24.753 | No |
| rs10883103 | 10 | 100220280 | G/A | -0.043356 | 0.008957 | 0.053694 | 0.017822 | 0.017831 | 0.016555 | 0.003470 | 0.016894 | -0.025900 | 0.035677 | 0.009857 | 0.032386 | 23.430 | No |
| rs7952436 | 11 | 67024534 | T/C | -0.136669 | 0.014889 | 0.015404 | 0.029136 | 0.036298 | 0.027368 | -0.023358 | 0.027700 | 0.000549 | 0.059556 | 0.013435 | 0.056026 | 84.258 | Yes |
| rs11049681 | 12 | 28661655 | G/A | -0.054792 | 0.008822 | 0.050591 | 0.017538 | -0.024439 | 0.016504 | -0.000528 | 0.016377 | 0.004379 | 0.034826 | -0.017394 | 0.032528 | 38.574 | Yes |
| rs7959830 | 12 | 66347368 | T/G | -0.065009 | 0.008671 | 0.012622 | 0.017417 | -0.001016 | 0.016030 | -0.011714 | 0.016322 | -0.002445 | 0.034592 | 0.009198 | 0.031694 | 56.209 | Yes |
| rs10748128 | 12 | 69827658 | T/G | 0.040045 | 0.008696 | 0.004144 | 0.017185 | -0.010979 | 0.016188 | 0.020605 | 0.016071 | -0.040719 | 0.033592 | 0.004549 | 0.031500 | 21.206 | No |

**Table S433:** Height $\rightarrow$ Age at first birth (74 SNPs, 30 at the stricter selection threshold) (continued)

| | | | | Exposure | | | | | | Outcome | | | | | | | |
|---|---|---|---|---|---|---|---|---|---|---|---|---|---|---|---|---|---|
| SNP | Chr | Position (bp) | EA/OA | $\hat{\gamma}_o$ | SE | $\hat{\gamma}_f$ | SE | $\hat{\gamma}_m$ | SE | $\hat{\beta}_o$ | SE | $\hat{\beta}_f$ | SE | $\hat{\beta}_m$ | SE | $F$ | Strict |
| rs2072593 | 12 | 93970026 | C/T | 0.056006 | 0.010114 | 0.004051 | 0.020202 | -0.018777 | 0.018881 | -0.000704 | 0.018779 | -0.010308 | 0.039172 | 0.019809 | 0.036160 | 30.664 | Yes |
| rs12829636 | 12 | 94639322 | G/A | 0.085904 | 0.018137 | -0.078389 | 0.035423 | -0.083420 | 0.033679 | 0.015320 | 0.033978 | -0.038018 | 0.070036 | -0.005491 | 0.064711 | 22.433 | No |
| rs10778161 | 12 | 102367384 | G/A | 0.045063 | 0.009394 | -0.016912 | 0.018761 | -0.019555 | 0.017279 | -0.012872 | 0.017725 | 0.054786 | 0.036784 | -0.015845 | 0.033402 | 23.011 | No |
| rs4942901 | 13 | 50548415 | T/C | 0.055032 | 0.009617 | -0.027043 | 0.019577 | 0.003686 | 0.017854 | -0.012477 | 0.018076 | 0.016982 | 0.038209 | 0.025460 | 0.035022 | 32.745 | Yes |
| rs2295164 | 14 | 92450384 | T/C | -0.047776 | 0.008496 | 0.041482 | 0.016798 | -0.001718 | 0.015497 | -0.016801 | 0.016080 | -0.022390 | 0.033354 | 0.046094 | 0.030438 | 31.622 | Yes |
| rs12592845 | 15 | 48684958 | T/C | -0.067784 | 0.014536 | 0.022943 | 0.028821 | 0.039249 | 0.026937 | -0.016722 | 0.026383 | 0.030814 | 0.053864 | 0.005885 | 0.050879 | 21.745 | No |
| rs35874463 | 15 | 67457698 | G/A | 0.080600 | 0.017213 | 0.001369 | 0.035040 | 0.012272 | 0.033075 | 0.014510 | 0.031100 | -0.097352 | 0.066524 | 0.081191 | 0.061228 | 21.926 | No |
| rs5742915 | 15 | 74336633 | C/T | 0.039501 | 0.008262 | -0.007920 | 0.016312 | -0.002092 | 0.015112 | 0.045604 | 0.015343 | 0.017476 | 0.031973 | -0.073879 | 0.029520 | 22.858 | No |
| rs4842838 | 15 | 84582124 | T/G | 0.056720 | 0.008263 | 0.015479 | 0.016357 | -0.026576 | 0.015346 | 0.002598 | 0.015326 | -0.028859 | 0.032370 | 0.040359 | 0.030262 | 47.119 | Yes |
| rs1516796 | 15 | 89353798 | A/C | 0.039288 | 0.008578 | -0.001272 | 0.016858 | -0.009328 | 0.015517 | -0.017850 | 0.016112 | 0.010643 | 0.033689 | 0.029371 | 0.030883 | 20.977 | No |
| rs28407189 | 15 | 89400680 | G/A | -0.138346 | 0.023735 | 0.047370 | 0.048157 | -0.080222 | 0.045666 | 0.005371 | 0.042674 | -0.024992 | 0.093160 | -0.027647 | 0.087843 | 33.975 | Yes |
| rs12148547 | 15 | 89446301 | A/G | -0.047538 | 0.009420 | 0.054422 | 0.018609 | -0.003463 | 0.017088 | -0.005334 | 0.017552 | 0.009882 | 0.036363 | -0.011809 | 0.033022 | 25.467 | No |
| rs2871865 | 15 | 99194896 | G/C | -0.075896 | 0.012901 | 0.012448 | 0.025747 | 0.012762 | 0.023822 | -0.024788 | 0.023825 | -0.002363 | 0.051770 | 0.041041 | 0.047582 | 34.609 | Yes |
| rs72755233 | 15 | 100692953 | A/G | -0.067792 | 0.012990 | 0.013854 | 0.025788 | -0.057035 | 0.024164 | 0.022622 | 0.024309 | 0.083428 | 0.052654 | -0.121315 | 0.048162 | 27.236 | No |
| rs78008686 | 16 | 71455088 | T/C | 0.096667 | 0.019265 | -0.143425 | 0.037455 | -0.004307 | 0.035298 | 0.084345 | 0.035545 | -0.049829 | 0.074330 | -0.134256 | 0.069852 | 25.178 | No |
| rs542939 | 17 | 27889986 | C/T | 0.046985 | 0.008690 | -0.024395 | 0.017121 | -0.006971 | 0.015956 | -0.045423 | 0.016133 | 0.065166 | 0.033880 | 0.019502 | 0.031355 | 29.233 | No |
| rs7405472 | 17 | 43222942 | C/G | -0.044347 | 0.009106 | 0.002892 | 0.018116 | 0.025140 | 0.016732 | -0.004154 | 0.017236 | 0.061712 | 0.036415 | -0.063714 | 0.033394 | 23.718 | No |
| rs9905385 | 17 | 59498250 | G/A | -0.063253 | 0.009021 | 0.017280 | 0.017817 | 0.008655 | 0.016324 | -0.005309 | 0.016964 | 0.060324 | 0.035353 | -0.037988 | 0.032071 | 49.165 | Yes |
| rs2854201 | 17 | 61947754 | A/G | 0.053546 | 0.009413 | -0.002523 | 0.018641 | -0.004038 | 0.017185 | -0.013520 | 0.017768 | -0.032932 | 0.037572 | 0.069621 | 0.034336 | 32.359 | Yes |
| rs35699973 | 18 | 20726731 | A/G | 0.059643 | 0.010361 | -0.014914 | 0.020965 | 0.038472 | 0.019123 | -0.013464 | 0.019440 | 0.047961 | 0.041123 | -0.028958 | 0.037203 | 33.137 | Yes |
| rs6054427 | 20 | 6635266 | A/G | -0.047730 | 0.008766 | 0.028634 | 0.017591 | -0.028130 | 0.016171 | 0.005523 | 0.016540 | -0.023487 | 0.034545 | 0.005535 | 0.031600 | 29.647 | No |
| rs143384 | 20 | 34025756 | G/A | 0.068549 | 0.008393 | 0.024968 | 0.016895 | 0.015584 | 0.015716 | -0.010987 | 0.015541 | 0.002818 | 0.032712 | 0.030161 | 0.030798 | 66.706 | Yes |
| rs3827339 | 22 | 33113688 | C/A | -0.052710 | 0.011359 | 0.030721 | 0.022258 | 0.022464 | 0.020529 | 0.004913 | 0.021258 | 0.007681 | 0.043443 | -0.027558 | 0.039608 | 21.533 | No |
| rs112004665 | 22 | 43637078 | T/C | -0.068016 | 0.013478 | 0.052076 | 0.026973 | 0.074933 | 0.024873 | -0.051652 | 0.025494 | 0.078894 | 0.052149 | 0.022292 | 0.047920 | 25.467 | No |

**Table S434:** Height $\rightarrow$ Age at menarche (74 SNPs, 30 at the stricter selection threshold)

| | | | | Exposure | | | | | | Outcome | | | | | | | |
|---|---|---|---|---|---|---|---|---|---|---|---|---|---|---|---|---|---|
| SNP | Chr | Position (bp) | EA/OA | $\hat{\gamma}_o$ | SE | $\hat{\gamma}_f$ | SE | $\hat{\gamma}_m$ | SE | $\hat{\beta}_o$ | SE | $\hat{\beta}_f$ | SE | $\hat{\beta}_m$ | SE | $F$ | Strict |
| rs721651 | 1 | 41563329 | C/A | -0.060690 | 0.010260 | 0.021075 | 0.020269 | 0.009006 | 0.018653 | -0.015843 | 0.016504 | 0.035215 | 0.032536 | 0.010181 | 0.029438 | 34.990 | Yes |
| rs945748 | 1 | 103483514 | T/C | -0.043491 | 0.008968 | 0.032649 | 0.017922 | 0.007728 | 0.016822 | 0.015324 | 0.014280 | -0.011458 | 0.028965 | -0.012484 | 0.026868 | 23.518 | No |
| rs61806196 | 1 | 119439951 | T/C | -0.108824 | 0.023418 | 0.122363 | 0.044189 | 0.012165 | 0.042512 | -0.019356 | 0.036324 | -0.016086 | 0.069725 | 0.045831 | 0.067112 | 21.595 | No |
| rs60077625 | 1 | 172098794 | A/G | 0.042251 | 0.009131 | 0.001804 | 0.017959 | -0.006785 | 0.016514 | -0.019474 | 0.014800 | 0.038677 | 0.028858 | -0.008860 | 0.026031 | 21.411 | No |
| rs12048049 | 1 | 218597297 | G/C | 0.048280 | 0.009447 | 0.001287 | 0.018748 | -0.017350 | 0.017264 | -0.016524 | 0.015271 | 0.023516 | 0.030736 | -0.000810 | 0.027874 | 26.118 | No |
| rs6720580 | 2 | 25270433 | C/T | 0.048594 | 0.008610 | -0.012745 | 0.017340 | -0.013117 | 0.015801 | 0.028489 | 0.013971 | -0.016191 | 0.027727 | -0.010077 | 0.025032 | 31.854 | Yes |
| rs3791679 | 2 | 56096892 | G/A | -0.072348 | 0.009832 | 0.016294 | 0.019742 | -0.021444 | 0.018310 | 0.016431 | 0.015721 | -0.025968 | 0.032027 | -0.004304 | 0.029477 | 54.146 | Yes |
| rs114707893 | 2 | 97566051 | T/C | -0.136710 | 0.026858 | 0.077278 | 0.052821 | 0.043739 | 0.049385 | -0.022332 | 0.043122 | 0.023026 | 0.084308 | 0.014754 | 0.075825 | 25.909 | No |
| rs921968 | 2 | 219272294 | T/G | 0.041795 | 0.008377 | -0.035530 | 0.016719 | 0.006683 | 0.015546 | 0.042319 | 0.013329 | -0.037482 | 0.026814 | -0.048907 | 0.024793 | 24.893 | No |
| rs55733211 | 2 | 220177603 | A/G | -0.156139 | 0.029340 | 0.085349 | 0.058089 | 0.045943 | 0.054644 | -0.099292 | 0.046466 | 0.112547 | 0.097362 | 0.089695 | 0.089580 | 28.321 | No |
| rs34855814 | 2 | 239795107 | T/C | -0.039908 | 0.008320 | 0.040431 | 0.016253 | 0.024668 | 0.015312 | -0.001171 | 0.013248 | 0.026997 | 0.026286 | -0.037160 | 0.024392 | 23.008 | No |
| rs2012641 | 3 | 37945154 | T/C | 0.054520 | 0.011421 | -0.023254 | 0.022455 | -0.060421 | 0.020938 | 0.031206 | 0.018428 | -0.019892 | 0.036382 | -0.036020 | 0.033377 | 22.788 | No |
| rs2564923 | 3 | 53103262 | G/A | -0.042782 | 0.008706 | 0.009493 | 0.017220 | 0.007710 | 0.015770 | -0.036594 | 0.014102 | 0.036690 | 0.028211 | 0.018795 | 0.025390 | 24.148 | No |
| rs6764764 | 3 | 134331167 | T/C | -0.041979 | 0.008785 | 0.006804 | 0.017523 | 0.036372 | 0.016148 | 0.004557 | 0.014206 | 0.015887 | 0.028267 | -0.022855 | 0.025610 | 22.834 | No |
| rs1344672 | 3 | 141125705 | G/C | 0.059563 | 0.008262 | 0.014313 | 0.016500 | 0.033567 | 0.015636 | 0.018274 | 0.013159 | -0.010908 | 0.026397 | -0.021488 | 0.024826 | 51.974 | Yes |
| rs764129 | 3 | 185547917 | T/C | 0.045099 | 0.008705 | -0.031237 | 0.017467 | -0.001044 | 0.015884 | -0.008490 | 0.014134 | 0.010462 | 0.028002 | 0.004248 | 0.025208 | 26.841 | No |
| rs13103931 | 4 | 17892400 | G/T | -0.073771 | 0.012267 | -0.018240 | 0.024278 | -0.002452 | 0.022291 | 0.003770 | 0.019689 | -0.047347 | 0.039051 | 0.025066 | 0.035600 | 36.166 | Yes |
| rs17720753 | 4 | 145578667 | C/T | 0.053938 | 0.008346 | -0.001731 | 0.016435 | 0.000215 | 0.015435 | 0.010738 | 0.013236 | -0.002215 | 0.026427 | -0.004031 | 0.024603 | 41.767 | Yes |
| rs35568075 | 4 | 172998242 | G/A | -0.040303 | 0.008647 | 0.017321 | 0.017268 | 0.055976 | 0.015902 | -0.013601 | 0.013993 | 0.026254 | 0.027890 | -0.003693 | 0.025313 | 21.724 | No |
| rs3846512 | 5 | 55022038 | C/T | -0.045433 | 0.008757 | 0.016547 | 0.017284 | 0.009777 | 0.015852 | -0.003883 | 0.014228 | -0.008819 | 0.028060 | 0.015047 | 0.025453 | 26.917 | No |
| rs4916664 | 5 | 88306561 | T/C | -0.043319 | 0.008566 | 0.013542 | 0.016923 | 0.014648 | 0.015502 | 0.031267 | 0.013944 | -0.021021 | 0.027390 | -0.034419 | 0.024605 | 25.574 | No |
| rs74528835 | 5 | 122028219 | G/A | -0.097937 | 0.021368 | 0.043307 | 0.042596 | 0.118188 | 0.041032 | 0.034613 | 0.034120 | -0.053427 | 0.069879 | -0.018998 | 0.067187 | 21.007 | No |
| rs56083751 | 5 | 131664638 | A/T | 0.039877 | 0.008583 | -0.001561 | 0.016903 | -0.003583 | 0.015535 | 0.005777 | 0.013956 | -0.048391 | 0.027587 | 0.054903 | 0.024848 | 21.586 | No |
| rs888678 | 5 | 134409321 | A/G | -0.039791 | 0.008438 | 0.025467 | 0.016690 | 0.008320 | 0.015667 | -0.020088 | 0.013420 | 0.019884 | 0.026555 | 0.007982 | 0.024591 | 22.238 | No |
| rs12198986 | 6 | 7720059 | A/G | 0.050642 | 0.008236 | -0.015788 | 0.016384 | 0.010015 | 0.015301 | -0.013384 | 0.013068 | -0.053033 | 0.026356 | 0.076625 | 0.024394 | 37.808 | Yes |

**Table S434:** Height → Age at menarche (74 SNPs, 30 at the stricter selection threshold) (continued)

| | | | | Exposure | | | | | | Outcome | | | | | | | |
|---|---|---|---|---|---|---|---|---|---|---|---|---|---|---|---|---|---|
| SNP | Chr | Position (bp) | EA/OA | $\hat{\gamma}_o$ | SE | $\hat{\gamma}_f$ | SE | $\hat{\gamma}_m$ | SE | $\hat{\beta}_o$ | SE | $\hat{\beta}_f$ | SE | $\hat{\beta}_m$ | SE | $F$ | Strict |
| rs41271299 | 6 | 19839415 | T/C | 0.118654 | 0.018661 | 0.001657 | 0.036630 | 0.023292 | 0.034846 | -0.033352 | 0.029917 | 0.090114 | 0.058784 | -0.057142 | 0.055070 | 40.429 | Yes |
| rs7766641 | 6 | 26184102 | A/G | -0.060900 | 0.009435 | -0.030328 | 0.018715 | 0.025731 | 0.017390 | -0.011003 | 0.014959 | 0.008494 | 0.029894 | -0.001135 | 0.027547 | 41.663 | Yes |
| rs2736171 | 6 | 31595487 | G/A | -0.044327 | 0.008623 | 0.034145 | 0.017312 | -0.026108 | 0.016122 | -0.003100 | 0.013689 | -0.002525 | 0.027934 | 0.014538 | 0.025732 | 26.425 | No |
| rs34942621 | 6 | 33646861 | T/C | -0.064512 | 0.012255 | 0.038371 | 0.024579 | 0.055010 | 0.022921 | -0.014872 | 0.019447 | 0.063245 | 0.039595 | -0.001732 | 0.036654 | 27.711 | No |
| rs2797964 | 6 | 34185755 | T/C | -0.092294 | 0.014724 | 0.031515 | 0.029688 | -0.030223 | 0.027123 | 0.058046 | 0.023665 | -0.004080 | 0.047524 | -0.091980 | 0.042770 | 39.291 | Yes |
| rs9401883 | 6 | 126797111 | G/A | 0.040676 | 0.008526 | -0.012483 | 0.017064 | 0.030332 | 0.015634 | -0.022680 | 0.013847 | -0.039405 | 0.027772 | 0.025377 | 0.025088 | 22.761 | No |
| rs6570507 | 6 | 142679572 | A/G | -0.051327 | 0.009060 | -0.051904 | 0.017839 | 0.035117 | 0.016768 | 0.024065 | 0.014404 | 0.003170 | 0.028335 | -0.033249 | 0.026433 | 32.095 | Yes |
| rs798497 | 7 | 2795957 | G/A | -0.050050 | 0.008864 | -0.022422 | 0.017634 | -0.003661 | 0.016585 | 0.015596 | 0.014106 | -0.029358 | 0.028492 | -0.008314 | 0.026333 | 31.882 | Yes |
| rs520161 | 7 | 28210660 | C/T | -0.051040 | 0.009084 | 0.008804 | 0.018014 | -0.009387 | 0.016961 | -0.011534 | 0.014325 | -0.016904 | 0.029118 | 0.036822 | 0.027112 | 31.569 | Yes |
| rs42041 | 7 | 92246744 | G/C | 0.068559 | 0.009616 | -0.010878 | 0.018930 | 0.004470 | 0.017741 | 0.001621 | 0.015182 | 0.001470 | 0.030279 | 0.004863 | 0.027962 | 50.832 | Yes |
| rs12056672 | 8 | 57177012 | A/G | 0.055769 | 0.010036 | -0.027666 | 0.019981 | 0.011443 | 0.018384 | 0.013587 | 0.016170 | 0.019036 | 0.032352 | -0.038444 | 0.029312 | 30.879 | Yes |
| rs17212354 | 8 | 74097990 | C/T | -0.056936 | 0.012416 | 0.048250 | 0.024248 | 0.056857 | 0.022805 | -0.017022 | 0.019997 | 0.013827 | 0.038875 | 0.019370 | 0.036508 | 21.029 | No |
| rs6470764 | 8 | 130725665 | T/C | -0.053513 | 0.010193 | 0.007093 | 0.020210 | 0.000017 | 0.018917 | 0.030980 | 0.016126 | -0.112206 | 0.032574 | 0.059301 | 0.030207 | 27.562 | No |
| rs733254 | 8 | 135638632 | A/C | -0.046067 | 0.009118 | 0.014804 | 0.018248 | 0.024046 | 0.017110 | -0.012782 | 0.014526 | 0.030631 | 0.029073 | -0.006761 | 0.027082 | 25.526 | No |
| rs11144688 | 9 | 78542286 | A/G | -0.064769 | 0.012761 | 0.015153 | 0.024969 | 0.008357 | 0.023520 | -0.026375 | 0.020173 | -0.046816 | 0.039518 | 0.118636 | 0.037043 | 25.761 | No |
| rs2274692 | 9 | 98224360 | G/C | 0.050500 | 0.008903 | 0.012802 | 0.017848 | -0.029045 | 0.016300 | 0.023647 | 0.014447 | -0.010722 | 0.028841 | -0.025972 | 0.025965 | 32.174 | Yes |
| rs7856267 | 9 | 99131139 | C/T | 0.059198 | 0.010707 | -0.025504 | 0.020968 | 0.000653 | 0.019514 | -0.002575 | 0.017264 | 0.063323 | 0.034060 | -0.034801 | 0.031290 | 30.569 | Yes |
| rs12156470 | 9 | 119150166 | G/T | 0.048958 | 0.010494 | -0.072819 | 0.020528 | -0.007287 | 0.019177 | 0.019310 | 0.017068 | 0.011478 | 0.033499 | -0.044219 | 0.030645 | 21.765 | No |
| rs7466269 | 9 | 133464084 | G/A | -0.043940 | 0.008575 | -0.008515 | 0.017133 | 0.030863 | 0.016120 | -0.016741 | 0.013615 | 0.039800 | 0.027643 | -0.006083 | 0.025676 | 26.257 | No |
| rs7092536 | 10 | 81131332 | C/A | -0.043210 | 0.008685 | 0.026210 | 0.017191 | -0.004988 | 0.015697 | 0.016927 | 0.013881 | 0.029152 | 0.027714 | -0.048624 | 0.024878 | 24.753 | No |
| rs10883103 | 10 | 100220280 | G/A | -0.043356 | 0.008957 | 0.053694 | 0.017822 | 0.017831 | 0.016555 | -0.009615 | 0.014449 | 0.031641 | 0.029070 | -0.023265 | 0.026414 | 23.430 | No |
| rs7952436 | 11 | 67024534 | T/C | -0.136669 | 0.014889 | 0.015404 | 0.029136 | 0.036298 | 0.027368 | 0.027241 | 0.023733 | -0.047243 | 0.048029 | -0.020284 | 0.044367 | 84.258 | Yes |
| rs11049681 | 12 | 28661655 | G/A | -0.054792 | 0.008822 | 0.050591 | 0.017538 | -0.024439 | 0.016504 | 0.002553 | 0.014007 | 0.015136 | 0.028183 | -0.024671 | 0.026218 | 38.574 | Yes |
| rs7959830 | 12 | 66347368 | T/G | -0.065009 | 0.008671 | 0.012622 | 0.017417 | -0.001016 | 0.016030 | -0.020347 | 0.013974 | 0.024365 | 0.028162 | 0.002612 | 0.025639 | 56.209 | Yes |
| rs10748128 | 12 | 69827658 | T/G | 0.040045 | 0.008696 | 0.004144 | 0.017185 | -0.010979 | 0.016188 | -0.005966 | 0.013796 | 0.023018 | 0.027471 | -0.006075 | 0.025583 | 21.206 | No |

**Table S434:** Height $\rightarrow$ Age at menarche (74 SNPs, 30 at the stricter selection threshold) (continued)

| | | | | Exposure | | | | | | Outcome | | | | | | | |
|---|---|---|---|---|---|---|---|---|---|---|---|---|---|---|---|---|---|
| SNP | Chr | Position (bp) | EA/OA | $\hat{\gamma}_o$ | SE | $\hat{\gamma}_f$ | SE | $\hat{\gamma}_m$ | SE | $\hat{\beta}_o$ | SE | $\hat{\beta}_f$ | SE | $\hat{\beta}_m$ | SE | $F$ | Strict |
| rs2072593 | 12 | 93970026 | C/T | 0.056006 | 0.010114 | 0.004051 | 0.020202 | -0.018777 | 0.018881 | -0.022039 | 0.016058 | -0.023514 | 0.032370 | 0.042264 | 0.029916 | 30.664 | Yes |
| rs12829636 | 12 | 94639322 | G/A | 0.085904 | 0.018137 | -0.078389 | 0.035423 | -0.083420 | 0.033679 | -0.005814 | 0.028928 | 0.041918 | 0.056264 | -0.055634 | 0.052332 | 22.433 | No |
| rs10778161 | 12 | 102367384 | G/A | 0.045063 | 0.009394 | -0.016912 | 0.018761 | -0.019555 | 0.017279 | -0.001674 | 0.015206 | -0.047439 | 0.030448 | 0.048302 | 0.027489 | 23.011 | No |
| rs4942901 | 13 | 50548415 | T/C | 0.055032 | 0.009617 | -0.027043 | 0.019577 | 0.003686 | 0.017854 | 0.006791 | 0.015485 | 0.035052 | 0.031599 | -0.021333 | 0.028533 | 32.745 | Yes |
| rs2295164 | 14 | 92450384 | T/C | -0.047776 | 0.008496 | 0.041482 | 0.016798 | -0.001718 | 0.015497 | -0.002237 | 0.013776 | -0.013082 | 0.027514 | 0.020046 | 0.024899 | 31.622 | Yes |
| rs12592845 | 15 | 48684958 | T/C | -0.067784 | 0.014536 | 0.022943 | 0.028821 | 0.039249 | 0.026937 | -0.019253 | 0.022704 | -0.008298 | 0.044948 | 0.060714 | 0.041753 | 21.745 | No |
| rs35874463 | 15 | 67457698 | G/A | 0.080600 | 0.017213 | 0.001369 | 0.035040 | 0.012272 | 0.033075 | -0.010699 | 0.027085 | -0.071604 | 0.054495 | 0.091029 | 0.050809 | 21.926 | No |
| rs5742915 | 15 | 74336633 | C/T | 0.039501 | 0.008262 | -0.007920 | 0.016312 | -0.002092 | 0.015112 | -0.000109 | 0.013186 | 0.019616 | 0.026273 | 0.026447 | 0.024027 | 22.858 | No |
| rs4842838 | 15 | 84582124 | T/G | 0.056720 | 0.008263 | 0.015479 | 0.016357 | -0.026576 | 0.015346 | -0.025868 | 0.013162 | 0.039181 | 0.026308 | 0.011208 | 0.024393 | 47.119 | Yes |
| rs1516796 | 15 | 89353798 | A/C | 0.039288 | 0.008578 | -0.001272 | 0.016858 | -0.009328 | 0.015517 | -0.006837 | 0.013868 | 0.010713 | 0.027510 | 0.010575 | 0.024917 | 20.977 | No |
| rs28407189 | 15 | 89400680 | G/A | -0.138346 | 0.023735 | 0.047370 | 0.048157 | -0.080222 | 0.045666 | -0.015140 | 0.037387 | -0.049940 | 0.076886 | 0.093198 | 0.071009 | 33.975 | Yes |
| rs12148547 | 15 | 89446301 | A/G | -0.047538 | 0.009420 | 0.054422 | 0.018609 | -0.003463 | 0.017088 | -0.000613 | 0.015232 | 0.012702 | 0.030268 | -0.011102 | 0.027238 | 25.467 | No |
| rs2871865 | 15 | 99194896 | G/C | -0.075896 | 0.012901 | 0.012448 | 0.025747 | 0.012762 | 0.023822 | 0.016996 | 0.020519 | -0.004437 | 0.041206 | -0.042531 | 0.037925 | 34.609 | Yes |
| rs72755233 | 15 | 100692953 | A/G | -0.067792 | 0.012990 | 0.013854 | 0.025788 | -0.057035 | 0.024164 | 0.003961 | 0.020771 | -0.025629 | 0.041540 | 0.035573 | 0.038727 | 27.236 | No |
| rs78008686 | 16 | 71455088 | T/C | 0.096667 | 0.019265 | -0.143425 | 0.037455 | -0.004307 | 0.035298 | 0.018975 | 0.030681 | -0.031242 | 0.059991 | 0.008650 | 0.055775 | 25.178 | No |
| rs542939 | 17 | 27889986 | C/T | 0.046985 | 0.008690 | -0.024395 | 0.017121 | -0.006971 | 0.015956 | 0.021586 | 0.013854 | -0.008633 | 0.027559 | -0.034292 | 0.025324 | 29.233 | No |
| rs7405472 | 17 | 43222942 | C/G | -0.044347 | 0.009106 | 0.002892 | 0.018116 | 0.025140 | 0.016732 | -0.003941 | 0.014750 | -0.013530 | 0.029199 | -0.007566 | 0.026549 | 23.718 | No |
| rs9905385 | 17 | 59498250 | G/A | -0.063253 | 0.009021 | 0.017280 | 0.017817 | 0.008655 | 0.016324 | 0.002281 | 0.014589 | -0.010113 | 0.028798 | 0.008021 | 0.026050 | 49.165 | Yes |
| rs2854201 | 17 | 61947754 | A/G | 0.053546 | 0.009413 | -0.002523 | 0.018641 | -0.004038 | 0.017185 | 0.005076 | 0.015211 | -0.042079 | 0.030243 | 0.030055 | 0.027412 | 32.359 | Yes |
| rs35699973 | 18 | 20726731 | A/G | 0.059643 | 0.010361 | -0.014914 | 0.020965 | 0.038472 | 0.019123 | -0.026657 | 0.016598 | -0.001103 | 0.033837 | 0.050884 | 0.030392 | 33.137 | Yes |
| rs6054427 | 20 | 6635266 | A/G | -0.047730 | 0.008766 | 0.028634 | 0.017591 | -0.028130 | 0.016171 | 0.008193 | 0.014172 | -0.015859 | 0.028307 | 0.009832 | 0.025576 | 29.647 | No |
| rs143384 | 20 | 34025756 | G/A | 0.068549 | 0.008393 | 0.024968 | 0.016895 | 0.015584 | 0.015716 | 0.017296 | 0.013304 | -0.030647 | 0.026840 | -0.024400 | 0.024903 | 66.706 | Yes |
| rs3827339 | 22 | 33113688 | C/A | -0.052710 | 0.011359 | 0.030721 | 0.022258 | 0.022464 | 0.020529 | -0.001345 | 0.018260 | 0.038241 | 0.035403 | -0.031691 | 0.032187 | 21.533 | No |
| rs112004665 | 22 | 43637078 | T/C | -0.068016 | 0.013478 | 0.052076 | 0.026973 | 0.074933 | 0.024873 | -0.010054 | 0.021633 | -0.005507 | 0.043337 | 0.034185 | 0.039507 | 25.467 | No |

**Table S435:** Height → Asthma (74 SNPs, 30 at the stricter selection threshold)

| | | | | Exposure | | | | | | Outcome | | | | | | | |
|---|---|---|---|---|---|---|---|---|---|---|---|---|---|---|---|---|---|
| SNP | Chr | Position (bp) | EA/OA | $\hat{\gamma}_o$ | SE | $\hat{\gamma}_f$ | SE | $\hat{\gamma}_m$ | SE | $\hat{\beta}_o$ | SE | $\hat{\beta}_f$ | SE | $\hat{\beta}_m$ | SE | $F$ | Strict |
| rs721651 | 1 | 41563329 | C/A | -0.060690 | 0.010260 | 0.021075 | 0.020269 | 0.009006 | 0.018653 | 0.004881 | 0.004648 | -0.001498 | 0.009301 | -0.009871 | 0.008505 | 34.990 | Yes |
| rs945748 | 1 | 103483514 | T/C | -0.043491 | 0.008968 | 0.032649 | 0.017922 | 0.007728 | 0.016822 | 0.002565 | 0.004036 | -0.003060 | 0.008166 | -0.001319 | 0.007624 | 23.518 | No |
| rs61806196 | 1 | 119439951 | T/C | -0.108824 | 0.023418 | 0.122363 | 0.044189 | 0.012165 | 0.042512 | -0.020662 | 0.010502 | 0.040302 | 0.020045 | 0.005656 | 0.019197 | 21.595 | No |
| rs60077625 | 1 | 172098794 | A/G | 0.042251 | 0.009131 | 0.001804 | 0.017959 | -0.006785 | 0.016514 | -0.003747 | 0.004183 | 0.018434 | 0.008278 | -0.009809 | 0.007516 | 21.411 | No |
| rs12048049 | 1 | 218597297 | G/C | 0.048280 | 0.009447 | 0.001287 | 0.018748 | -0.017350 | 0.017264 | 0.000011 | 0.004305 | 0.006065 | 0.008615 | -0.006163 | 0.007882 | 26.118 | No |
| rs6720580 | 2 | 25270433 | C/T | 0.048594 | 0.008610 | -0.012745 | 0.017340 | -0.013117 | 0.015801 | -0.000809 | 0.003955 | 0.010601 | 0.007945 | -0.010736 | 0.007185 | 31.854 | Yes |
| rs3791679 | 2 | 56096892 | G/A | -0.072348 | 0.009832 | 0.016294 | 0.019742 | -0.021444 | 0.018310 | 0.002255 | 0.004406 | -0.008959 | 0.008988 | 0.002182 | 0.008300 | 54.146 | Yes |
| rs114707893 | 2 | 97566051 | T/C | -0.136710 | 0.026858 | 0.077278 | 0.052821 | 0.043739 | 0.049385 | 0.005721 | 0.011973 | 0.029992 | 0.023993 | -0.033211 | 0.022254 | 25.909 | No |
| rs921968 | 2 | 219272294 | T/G | 0.041795 | 0.008377 | -0.035530 | 0.016719 | 0.006683 | 0.015546 | -0.003928 | 0.003754 | 0.001301 | 0.007610 | 0.003540 | 0.007044 | 24.893 | No |
| rs55733211 | 2 | 220177603 | A/G | -0.156139 | 0.029340 | 0.085349 | 0.058089 | 0.045943 | 0.054644 | 0.005684 | 0.013235 | 0.026780 | 0.026613 | -0.029831 | 0.024860 | 28.321 | No |
| rs34855814 | 2 | 239795107 | T/C | -0.039908 | 0.008320 | 0.040431 | 0.016253 | 0.024668 | 0.015312 | -0.000343 | 0.003740 | -0.003537 | 0.007420 | 0.002098 | 0.006950 | 23.008 | No |
| rs2012641 | 3 | 37945154 | T/C | 0.054520 | 0.011421 | -0.023254 | 0.022455 | -0.060421 | 0.020938 | 0.007274 | 0.005172 | 0.009041 | 0.010306 | -0.018539 | 0.009514 | 22.788 | No |
| rs2564923 | 3 | 53103262 | G/A | -0.042782 | 0.008706 | 0.009493 | 0.017220 | 0.007710 | 0.015770 | 0.001445 | 0.003975 | -0.001870 | 0.007915 | 0.002602 | 0.007191 | 24.148 | No |
| rs6764764 | 3 | 134331167 | T/C | -0.041979 | 0.008785 | 0.006804 | 0.017523 | 0.036372 | 0.016148 | 0.004329 | 0.004016 | -0.017176 | 0.008059 | 0.007676 | 0.007358 | 22.834 | No |
| rs1344672 | 3 | 141125705 | G/C | 0.059563 | 0.008262 | 0.014313 | 0.016500 | 0.033567 | 0.015636 | 0.003449 | 0.003700 | 0.001860 | 0.007513 | -0.003401 | 0.007077 | 51.974 | Yes |
| rs764129 | 3 | 185547917 | T/C | 0.045099 | 0.008705 | -0.031237 | 0.017467 | -0.001044 | 0.015884 | -0.001513 | 0.004003 | -0.005042 | 0.008028 | 0.010502 | 0.007238 | 26.841 | No |
| rs13103931 | 4 | 17892400 | G/T | -0.073771 | 0.012267 | -0.018240 | 0.024278 | -0.002452 | 0.022291 | 0.004245 | 0.005565 | 0.013944 | 0.011072 | -0.017898 | 0.010142 | 36.166 | Yes |
| rs17720753 | 4 | 145578667 | C/T | 0.053938 | 0.008346 | -0.001731 | 0.016435 | 0.000215 | 0.015435 | 0.004919 | 0.003731 | 0.001405 | 0.007502 | -0.008528 | 0.007007 | 41.767 | Yes |
| rs35568075 | 4 | 172998242 | G/A | -0.040303 | 0.008647 | 0.017321 | 0.017268 | 0.055976 | 0.015902 | -0.001222 | 0.003961 | -0.005591 | 0.007944 | 0.007898 | 0.007255 | 21.724 | No |
| rs3846512 | 5 | 55022038 | C/T | -0.045433 | 0.008757 | 0.016547 | 0.017284 | 0.009777 | 0.015852 | -0.010302 | 0.004007 | -0.004327 | 0.007951 | 0.022395 | 0.007234 | 26.917 | No |
| rs4916664 | 5 | 88306561 | T/C | -0.043319 | 0.008566 | 0.013542 | 0.016923 | 0.014648 | 0.015502 | -0.000872 | 0.003919 | 0.001377 | 0.007791 | 0.001453 | 0.007068 | 25.574 | No |
| rs74528835 | 5 | 122028219 | G/A | -0.097937 | 0.021368 | 0.043307 | 0.042596 | 0.118188 | 0.041032 | -0.006772 | 0.009559 | 0.019858 | 0.019555 | -0.006968 | 0.018623 | 21.007 | No |
| rs56083751 | 5 | 131664638 | A/T | 0.039877 | 0.008583 | -0.001561 | 0.016903 | -0.003583 | 0.015535 | -0.006709 | 0.003928 | -0.009013 | 0.007776 | 0.007694 | 0.007060 | 21.586 | No |
| rs888678 | 5 | 134409321 | A/G | -0.039791 | 0.008438 | 0.025467 | 0.016690 | 0.008320 | 0.015667 | 0.000607 | 0.003772 | -0.004450 | 0.007611 | 0.005402 | 0.007107 | 22.238 | No |
| rs12198986 | 6 | 7720059 | A/G | 0.050642 | 0.008236 | -0.015788 | 0.016384 | 0.010015 | 0.015301 | -0.003052 | 0.003688 | 0.007404 | 0.007453 | 0.000609 | 0.006935 | 37.808 | Yes |

**Table S435:** Height → Asthma (74 SNPs, 30 at the stricter selection threshold) (continued)

| | | | | Exposure | | | | | | Outcome | | | | | | | |
|---|---|---|---|---|---|---|---|---|---|---|---|---|---|---|---|---|---|
| SNP | Chr | Position (bp) | EA/OA | $\hat{\gamma}_o$ | SE | $\hat{\gamma}_f$ | SE | $\hat{\gamma}_m$ | SE | $\hat{\beta}_o$ | SE | $\hat{\beta}_f$ | SE | $\hat{\beta}_m$ | SE | $F$ | Strict |
| rs41271299 | 6 | 19839415 | T/C | 0.118654 | 0.018661 | 0.001657 | 0.036630 | 0.023292 | 0.034846 | 0.002535 | 0.008349 | -0.015922 | 0.016669 | 0.012036 | 0.015729 | 40.429 | Yes |
| rs7766641 | 6 | 26184102 | A/G | -0.060900 | 0.009435 | -0.030328 | 0.018715 | 0.025731 | 0.017390 | 0.002468 | 0.004227 | -0.003899 | 0.008515 | 0.003312 | 0.007902 | 41.663 | Yes |
| rs2736171 | 6 | 31595487 | G/A | -0.044327 | 0.008623 | 0.034145 | 0.017312 | -0.026108 | 0.016122 | 0.003305 | 0.003886 | -0.002182 | 0.007932 | -0.001622 | 0.007345 | 26.425 | No |
| rs34942621 | 6 | 33646861 | T/C | -0.064512 | 0.012255 | 0.038371 | 0.024579 | 0.055010 | 0.022921 | -0.003199 | 0.005481 | 0.002946 | 0.011224 | -0.003854 | 0.010413 | 27.711 | No |
| rs2797964 | 6 | 34185755 | T/C | -0.092294 | 0.014724 | 0.031515 | 0.029688 | -0.030223 | 0.027123 | -0.006606 | 0.006630 | 0.001370 | 0.013469 | 0.011454 | 0.012260 | 39.291 | Yes |
| rs9401883 | 6 | 126797111 | G/A | 0.040676 | 0.008526 | -0.012483 | 0.017064 | 0.030332 | 0.015634 | 0.001870 | 0.003911 | 0.006855 | 0.007871 | -0.008441 | 0.007158 | 22.761 | No |
| rs6570507 | 6 | 142679572 | A/G | -0.051327 | 0.009060 | -0.051904 | 0.017839 | 0.035117 | 0.016768 | -0.003096 | 0.004060 | -0.007736 | 0.008149 | 0.010758 | 0.007615 | 32.095 | Yes |
| rs798497 | 7 | 2795957 | G/A | -0.050050 | 0.008864 | -0.022422 | 0.017634 | -0.003661 | 0.016585 | 0.003692 | 0.003988 | -0.007470 | 0.008036 | -0.002060 | 0.007516 | 31.882 | Yes |
| rs520161 | 7 | 28210660 | C/T | -0.051040 | 0.009084 | 0.008804 | 0.018014 | -0.009387 | 0.016961 | 0.002611 | 0.004057 | 0.003774 | 0.008215 | -0.010727 | 0.007679 | 31.569 | Yes |
| rs42041 | 7 | 92246744 | G/C | 0.068559 | 0.009616 | -0.010878 | 0.018930 | 0.004470 | 0.017741 | -0.000673 | 0.004303 | 0.014373 | 0.008608 | -0.011016 | 0.008026 | 50.832 | Yes |
| rs12056672 | 8 | 57177012 | A/G | 0.055769 | 0.010036 | -0.027666 | 0.019981 | 0.011443 | 0.018384 | -0.001863 | 0.004567 | 0.008783 | 0.009162 | -0.007157 | 0.008374 | 30.879 | Yes |
| rs17212354 | 8 | 74097990 | C/T | -0.056936 | 0.012416 | 0.048250 | 0.024248 | 0.056857 | 0.022805 | -0.003071 | 0.005603 | 0.003040 | 0.011097 | -0.000755 | 0.010376 | 21.029 | No |
| rs6470764 | 8 | 130725665 | T/C | -0.053513 | 0.010193 | 0.007093 | 0.020210 | 0.000017 | 0.018917 | 0.001193 | 0.004568 | -0.010354 | 0.009208 | 0.005798 | 0.008593 | 27.562 | No |
| rs733254 | 8 | 135638632 | A/C | -0.046067 | 0.009118 | 0.014804 | 0.018248 | 0.024046 | 0.017110 | -0.000787 | 0.004086 | 0.010327 | 0.008289 | -0.009559 | 0.007745 | 25.526 | No |
| rs11144688 | 9 | 78542286 | A/G | -0.064769 | 0.012761 | 0.015153 | 0.024969 | 0.008357 | 0.023520 | 0.006479 | 0.005693 | 0.002708 | 0.011348 | -0.014017 | 0.010639 | 25.761 | No |
| rs2274692 | 9 | 98224360 | G/C | 0.050500 | 0.008903 | 0.012802 | 0.017848 | -0.029045 | 0.016300 | 0.004809 | 0.004074 | -0.003077 | 0.008197 | -0.006214 | 0.007432 | 32.174 | Yes |
| rs7856267 | 9 | 99131139 | C/T | 0.059198 | 0.010707 | -0.025504 | 0.020968 | 0.000653 | 0.019514 | 0.000244 | 0.004854 | -0.008661 | 0.009629 | 0.008366 | 0.008873 | 30.569 | Yes |
| rs12156470 | 9 | 119150166 | G/T | 0.048958 | 0.010494 | -0.072819 | 0.020528 | -0.007287 | 0.019177 | 0.006744 | 0.004788 | -0.003947 | 0.009459 | -0.011572 | 0.008742 | 21.765 | No |
| rs7466269 | 9 | 133464084 | G/A | -0.043940 | 0.008575 | -0.008515 | 0.017133 | 0.030863 | 0.016120 | -0.004858 | 0.003846 | -0.005655 | 0.007808 | 0.012563 | 0.007300 | 26.257 | No |
| rs7092536 | 10 | 81131332 | C/A | -0.043210 | 0.008685 | 0.026210 | 0.017191 | -0.004988 | 0.015697 | 0.003437 | 0.003957 | -0.014594 | 0.007866 | 0.006920 | 0.007131 | 24.753 | No |
| rs10883103 | 10 | 100220280 | G/A | -0.043356 | 0.008957 | 0.053694 | 0.017822 | 0.017831 | 0.016555 | 0.003695 | 0.004088 | -0.015767 | 0.008189 | 0.007070 | 0.007533 | 23.430 | No |
| rs7952436 | 11 | 67024534 | T/C | -0.136669 | 0.014889 | 0.015404 | 0.029136 | 0.036298 | 0.027368 | 0.007702 | 0.006680 | -0.014434 | 0.013325 | 0.005025 | 0.012441 | 84.258 | Yes |
| rs11049681 | 12 | 28661655 | G/A | -0.054792 | 0.008822 | 0.050591 | 0.017538 | -0.024439 | 0.016504 | -0.002454 | 0.003950 | -0.003538 | 0.007992 | 0.006868 | 0.007478 | 38.574 | Yes |
| rs7959830 | 12 | 66347368 | T/G | -0.065009 | 0.008671 | 0.012622 | 0.017417 | -0.001016 | 0.016030 | 0.004301 | 0.003967 | -0.007322 | 0.007990 | 0.003258 | 0.007284 | 56.209 | Yes |
| rs10748128 | 12 | 69827658 | T/G | 0.040045 | 0.008696 | 0.004144 | 0.017185 | -0.010979 | 0.016188 | -0.000057 | 0.003896 | 0.000394 | 0.007844 | -0.003725 | 0.007350 | 21.206 | No |

**Table S435:** Height $\rightarrow$ Asthma (74 SNPs, 30 at the stricter selection threshold) (continued)

| | | | | Exposure | | | | | | Outcome | | | | | | | |
|---|---|---|---|---|---|---|---|---|---|---|---|---|---|---|---|---|---|
| SNP | Chr | Position (bp) | EA/OA | $\hat{\gamma}_o$ | SE | $\hat{\gamma}_f$ | SE | $\hat{\gamma}_m$ | SE | $\hat{\beta}_o$ | SE | $\hat{\beta}_f$ | SE | $\hat{\beta}_m$ | SE | $F$ | Strict |
| rs2072593 | 12 | 93970026 | C/T | 0.056006 | 0.010114 | 0.004051 | 0.020202 | -0.018777 | 0.018881 | -0.003158 | 0.004535 | 0.008720 | 0.009193 | -0.001169 | 0.008550 | 30.664 | Yes |
| rs12829636 | 12 | 94639322 | G/A | 0.085904 | 0.018137 | -0.078389 | 0.035423 | -0.083420 | 0.033679 | -0.012431 | 0.008157 | 0.044898 | 0.016124 | -0.022052 | 0.015194 | 22.433 | No |
| rs10778161 | 12 | 102367384 | G/A | 0.045063 | 0.009394 | -0.016912 | 0.018761 | -0.019555 | 0.017279 | 0.011031 | 0.004299 | -0.008616 | 0.008662 | -0.014612 | 0.007897 | 23.011 | No |
| rs4942901 | 13 | 50548415 | T/C | 0.055032 | 0.009617 | -0.027043 | 0.019577 | 0.003686 | 0.017854 | -0.005882 | 0.004392 | -0.009976 | 0.009002 | 0.021312 | 0.008158 | 32.745 | Yes |
| rs2295164 | 14 | 92450384 | T/C | -0.047776 | 0.008496 | 0.041482 | 0.016798 | -0.001718 | 0.015497 | 0.003025 | 0.003907 | -0.012917 | 0.007761 | 0.007643 | 0.007073 | 31.622 | Yes |
| rs12592845 | 15 | 48684958 | T/C | -0.067784 | 0.014536 | 0.022943 | 0.028821 | 0.039249 | 0.026937 | -0.001735 | 0.006504 | 0.004251 | 0.013103 | -0.000740 | 0.012172 | 21.745 | No |
| rs35874463 | 15 | 67457698 | G/A | 0.080600 | 0.017213 | 0.001369 | 0.035040 | 0.012272 | 0.033075 | 0.010661 | 0.007702 | 0.008526 | 0.015838 | -0.012838 | 0.014876 | 21.926 | No |
| rs5742915 | 15 | 74336633 | C/T | 0.039501 | 0.008262 | -0.007920 | 0.016312 | -0.002092 | 0.015112 | 0.000938 | 0.003718 | -0.000064 | 0.007436 | 0.001270 | 0.006858 | 22.858 | No |
| rs4842838 | 15 | 84582124 | T/G | 0.056720 | 0.008263 | 0.015479 | 0.016357 | -0.026576 | 0.015346 | -0.007538 | 0.003705 | -0.003666 | 0.007460 | 0.007308 | 0.006969 | 47.119 | Yes |
| rs1516796 | 15 | 89353798 | A/C | 0.039288 | 0.008578 | -0.001272 | 0.016858 | -0.009328 | 0.015517 | -0.000391 | 0.003925 | 0.004961 | 0.007757 | -0.003039 | 0.007074 | 20.977 | No |
| rs28407189 | 15 | 89400680 | G/A | -0.138346 | 0.023735 | 0.047370 | 0.048157 | -0.080222 | 0.045666 | -0.001826 | 0.010676 | -0.006122 | 0.021969 | 0.009739 | 0.020669 | 33.975 | Yes |
| rs12148547 | 15 | 89446301 | A/G | -0.047538 | 0.009420 | 0.054422 | 0.018609 | -0.003463 | 0.017088 | -0.002134 | 0.004289 | -0.000521 | 0.008566 | 0.005150 | 0.007812 | 25.467 | No |
| rs2871865 | 15 | 99194896 | G/C | -0.075896 | 0.012901 | 0.012448 | 0.025747 | 0.012762 | 0.023822 | 0.005132 | 0.005786 | -0.001652 | 0.011647 | -0.006187 | 0.010756 | 34.609 | Yes |
| rs72755233 | 15 | 100692953 | A/G | -0.067792 | 0.012990 | 0.013854 | 0.025788 | -0.057035 | 0.024164 | 0.005090 | 0.005814 | -0.003855 | 0.011763 | -0.001721 | 0.010986 | 27.236 | No |
| rs78008686 | 16 | 71455088 | T/C | 0.096667 | 0.019265 | -0.143425 | 0.037455 | -0.004307 | 0.035298 | -0.003247 | 0.008664 | -0.004084 | 0.017090 | 0.014650 | 0.016025 | 25.178 | No |
| rs542939 | 17 | 27889986 | C/T | 0.046985 | 0.008690 | -0.024395 | 0.017121 | -0.006971 | 0.015956 | 0.001403 | 0.003893 | -0.004474 | 0.007825 | 0.002206 | 0.007243 | 29.233 | No |
| rs7405472 | 17 | 43222942 | C/G | -0.044347 | 0.009106 | 0.002892 | 0.018116 | 0.025140 | 0.016732 | 0.004202 | 0.004161 | 0.005479 | 0.008324 | -0.004879 | 0.007621 | 23.718 | No |
| rs9905385 | 17 | 59498250 | G/A | -0.063253 | 0.009021 | 0.017280 | 0.017817 | 0.008655 | 0.016324 | -0.002469 | 0.004127 | -0.001069 | 0.008185 | 0.006674 | 0.007430 | 49.165 | Yes |
| rs2854201 | 17 | 61947754 | A/G | 0.053546 | 0.009413 | -0.002523 | 0.018641 | -0.004038 | 0.017185 | 0.000101 | 0.004284 | 0.006768 | 0.008528 | -0.013470 | 0.007782 | 32.359 | Yes |
| rs35699973 | 18 | 20726731 | A/G | 0.059643 | 0.010361 | -0.014914 | 0.020965 | 0.038472 | 0.019123 | 0.004302 | 0.004689 | -0.020177 | 0.009560 | 0.014917 | 0.008687 | 33.137 | Yes |
| rs6054427 | 20 | 6635266 | A/G | -0.047730 | 0.008766 | 0.028634 | 0.017591 | -0.028130 | 0.016171 | 0.006552 | 0.004016 | -0.028510 | 0.008086 | 0.013081 | 0.007362 | 29.647 | No |
| rs143384 | 20 | 34025756 | G/A | 0.068549 | 0.008393 | 0.024968 | 0.016895 | 0.015584 | 0.015716 | -0.001036 | 0.003758 | 0.010095 | 0.007693 | -0.007637 | 0.007144 | 66.706 | Yes |
| rs3827339 | 22 | 33113688 | C/A | -0.052710 | 0.011359 | 0.030721 | 0.022258 | 0.022464 | 0.020529 | -0.000301 | 0.005159 | 0.000025 | 0.010211 | -0.001073 | 0.009353 | 21.533 | No |
| rs112004665 | 22 | 43637078 | T/C | -0.068016 | 0.013478 | 0.052076 | 0.026973 | 0.074933 | 0.024873 | -0.003306 | 0.006116 | 0.003661 | 0.012319 | 0.003645 | 0.011311 | 25.467 | No |

**Table S436:** Height $\rightarrow$ BMI (74 SNPs, 30 at the stricter selection threshold)

| | | | | Exposure | | | | | | Outcome | | | | | | | |
|---|---|---|---|---|---|---|---|---|---|---|---|---|---|---|---|---|---|
| SNP | Chr | Position (bp) | EA/OA | $\hat{\gamma}_o$ | SE | $\hat{\gamma}_f$ | SE | $\hat{\gamma}_m$ | SE | $\hat{\beta}_o$ | SE | $\hat{\beta}_f$ | SE | $\hat{\beta}_m$ | SE | $F$ | Strict |
| rs721651 | 1 | 41563329 | C/A | -0.060690 | 0.010260 | 0.021075 | 0.020269 | 0.009006 | 0.018653 | 0.012020 | 0.012017 | -0.029449 | 0.024258 | -0.006574 | 0.022229 | 34.990 | Yes |
| rs945748 | 1 | 103483514 | T/C | -0.043491 | 0.008968 | 0.032649 | 0.017922 | 0.007728 | 0.016822 | -0.001250 | 0.010468 | 0.032411 | 0.021343 | -0.020195 | 0.019952 | 23.518 | No |
| rs61806196 | 1 | 119439951 | T/C | -0.108824 | 0.023418 | 0.122363 | 0.044189 | 0.012165 | 0.042512 | 0.019672 | 0.027317 | -0.069047 | 0.052552 | 0.035647 | 0.050382 | 21.595 | No |
| rs60077625 | 1 | 172098794 | A/G | 0.042251 | 0.009131 | 0.001804 | 0.017959 | -0.006785 | 0.016514 | -0.004209 | 0.010759 | 0.017049 | 0.021563 | -0.011306 | 0.019661 | 21.411 | No |
| rs12048049 | 1 | 218597297 | G/C | 0.048280 | 0.009447 | 0.001287 | 0.018748 | -0.017350 | 0.017264 | -0.009076 | 0.011109 | 0.058420 | 0.022457 | -0.035491 | 0.020589 | 26.118 | No |
| rs6720580 | 2 | 25270433 | C/T | 0.048594 | 0.008610 | -0.012745 | 0.017340 | -0.013117 | 0.015801 | -0.042445 | 0.010161 | -0.001476 | 0.020688 | 0.026555 | 0.018763 | 31.854 | Yes |
| rs3791679 | 2 | 56096892 | G/A | -0.072348 | 0.009832 | 0.016294 | 0.019742 | -0.021444 | 0.018310 | 0.011120 | 0.011445 | -0.016453 | 0.023517 | 0.007294 | 0.021763 | 54.146 | Yes |
| rs114707893 | 2 | 97566051 | T/C | -0.136710 | 0.026858 | 0.077278 | 0.052821 | 0.043739 | 0.049385 | -0.001430 | 0.031188 | 0.034962 | 0.062530 | 0.004664 | 0.058198 | 25.909 | No |
| rs921968 | 2 | 219272294 | T/G | 0.041795 | 0.008377 | -0.035530 | 0.016719 | 0.006683 | 0.015546 | -0.010065 | 0.009753 | 0.004724 | 0.019884 | -0.002006 | 0.018437 | 24.893 | No |
| rs55733211 | 2 | 220177603 | A/G | -0.156139 | 0.029340 | 0.085349 | 0.058089 | 0.045943 | 0.054644 | 0.022700 | 0.034286 | -0.068301 | 0.069571 | 0.042579 | 0.065189 | 28.321 | No |
| rs34855814 | 2 | 239795107 | T/C | -0.039908 | 0.008320 | 0.040431 | 0.016253 | 0.024668 | 0.015312 | 0.020625 | 0.009702 | -0.046936 | 0.019392 | 0.018534 | 0.018190 | 23.008 | No |
| rs2012641 | 3 | 37945154 | T/C | 0.054520 | 0.011421 | -0.023254 | 0.022455 | -0.060421 | 0.020938 | -0.013297 | 0.013368 | 0.027472 | 0.026844 | -0.008446 | 0.024880 | 22.788 | No |
| rs2564923 | 3 | 53103262 | G/A | -0.042782 | 0.008706 | 0.009493 | 0.017220 | 0.007710 | 0.015770 | 0.002288 | 0.010242 | 0.008954 | 0.020637 | 0.008495 | 0.018790 | 24.148 | No |
| rs6764764 | 3 | 134331167 | T/C | -0.041979 | 0.008785 | 0.006804 | 0.017523 | 0.036372 | 0.016148 | 0.019062 | 0.010343 | -0.057914 | 0.020992 | 0.021462 | 0.019212 | 22.834 | No |
| rs1344672 | 3 | 141125705 | G/C | 0.059563 | 0.008262 | 0.014313 | 0.016500 | 0.033567 | 0.015636 | 0.000956 | 0.009616 | -0.030563 | 0.019650 | 0.031935 | 0.018520 | 51.974 | Yes |
| rs764129 | 3 | 185547917 | T/C | 0.045099 | 0.008705 | -0.031237 | 0.017467 | -0.001044 | 0.015884 | 0.005311 | 0.010282 | -0.014411 | 0.020903 | 0.000089 | 0.018912 | 26.841 | No |
| rs13103931 | 4 | 17892400 | G/T | -0.073771 | 0.012267 | -0.018240 | 0.024278 | -0.002452 | 0.022291 | 0.021614 | 0.014368 | -0.014785 | 0.028928 | -0.000048 | 0.026531 | 36.166 | Yes |
| rs17720753 | 4 | 145578667 | C/T | 0.053938 | 0.008346 | -0.001731 | 0.016435 | 0.000215 | 0.015435 | -0.006733 | 0.009707 | 0.007204 | 0.019627 | 0.000089 | 0.018354 | 41.767 | Yes |
| rs35568075 | 4 | 172998242 | G/A | -0.040303 | 0.008647 | 0.017321 | 0.017268 | 0.055976 | 0.015902 | 0.001546 | 0.010195 | -0.011484 | 0.020693 | 0.008507 | 0.018945 | 21.724 | No |
| rs3846512 | 5 | 55022038 | C/T | -0.045433 | 0.008757 | 0.016547 | 0.017284 | 0.009777 | 0.015852 | 0.008038 | 0.010319 | 0.000315 | 0.020700 | 0.003401 | 0.018878 | 26.917 | No |
| rs4916664 | 5 | 88306561 | T/C | -0.043319 | 0.008566 | 0.013542 | 0.016923 | 0.014648 | 0.015502 | 0.011030 | 0.010092 | -0.007774 | 0.020275 | -0.006041 | 0.018462 | 25.574 | No |
| rs74528835 | 5 | 122028219 | G/A | -0.097937 | 0.021368 | 0.043307 | 0.042596 | 0.118188 | 0.041032 | 0.017431 | 0.024877 | 0.027905 | 0.051154 | -0.081175 | 0.048806 | 21.007 | No |
| rs56083751 | 5 | 131664638 | A/T | 0.039877 | 0.008583 | -0.001561 | 0.016903 | -0.003583 | 0.015535 | 0.002143 | 0.010110 | 0.020637 | 0.020249 | -0.027090 | 0.018451 | 21.586 | No |
| rs888678 | 5 | 134409321 | A/G | -0.039791 | 0.008438 | 0.025467 | 0.016690 | 0.008320 | 0.015667 | 0.012719 | 0.009809 | -0.009586 | 0.019901 | -0.005418 | 0.018611 | 22.238 | No |
| rs12198986 | 6 | 7720059 | A/G | 0.050642 | 0.008236 | -0.015788 | 0.016384 | 0.010015 | 0.015301 | 0.003776 | 0.009588 | 0.010047 | 0.019505 | -0.020339 | 0.018153 | 37.808 | Yes |

**Table S436:** Height $\rightarrow$ BMI (74 SNPs, 30 at the stricter selection threshold) (continued)

| | | | | Exposure | | | | | | Outcome | | | | | | | |
|---|---|---|---|---|---|---|---|---|---|---|---|---|---|---|---|---|---|
| SNP | Chr | Position (bp) | EA/OA | $\hat{\gamma}_o$ | SE | $\hat{\gamma}_f$ | SE | $\hat{\gamma}_m$ | SE | $\hat{\beta}_o$ | SE | $\hat{\beta}_f$ | SE | $\hat{\beta}_m$ | SE | $F$ | Strict |
| rs41271299 | 6 | 19839415 | T/C | 0.118654 | 0.018661 | 0.001657 | 0.036630 | 0.023292 | 0.034846 | 0.005062 | 0.021732 | -0.045062 | 0.043676 | 0.027956 | 0.041255 | 40.429 | Yes |
| rs7766641 | 6 | 26184102 | A/G | -0.060900 | 0.009435 | -0.030328 | 0.018715 | 0.025731 | 0.017390 | -0.007859 | 0.010986 | 0.024701 | 0.022263 | -0.038534 | 0.020668 | 41.663 | Yes |
| rs2736171 | 6 | 31595487 | G/A | -0.044327 | 0.008623 | 0.034145 | 0.017312 | -0.026108 | 0.016122 | 0.017291 | 0.010075 | -0.023859 | 0.020701 | 0.011815 | 0.019197 | 26.425 | No |
| rs34942621 | 6 | 33646861 | T/C | -0.064512 | 0.012255 | 0.038371 | 0.024579 | 0.055010 | 0.022921 | -0.001467 | 0.014258 | -0.003966 | 0.029341 | 0.013162 | 0.027242 | 27.711 | No |
| rs2797964 | 6 | 34185755 | T/C | -0.092294 | 0.014724 | 0.031515 | 0.029688 | -0.030223 | 0.027123 | -0.003797 | 0.017192 | 0.030306 | 0.035287 | -0.020705 | 0.032161 | 39.291 | Yes |
| rs9401883 | 6 | 126797111 | G/A | 0.040676 | 0.008526 | -0.012483 | 0.017064 | 0.030332 | 0.015634 | -0.007232 | 0.010054 | 0.023844 | 0.020491 | -0.027729 | 0.018686 | 22.761 | No |
| rs6570507 | 6 | 142679572 | A/G | -0.051327 | 0.009060 | -0.051904 | 0.017839 | 0.035117 | 0.016768 | 0.007045 | 0.010547 | 0.010747 | 0.021317 | -0.009454 | 0.019969 | 32.095 | Yes |
| rs798497 | 7 | 2795957 | G/A | -0.050050 | 0.008864 | -0.022422 | 0.017634 | -0.003661 | 0.016585 | -0.016379 | 0.010345 | 0.023927 | 0.021001 | 0.000246 | 0.019681 | 31.882 | Yes |
| rs520161 | 7 | 28210660 | C/T | -0.051040 | 0.009084 | 0.008804 | 0.018014 | -0.009387 | 0.016961 | 0.007737 | 0.010559 | -0.002264 | 0.021481 | 0.002848 | 0.020111 | 31.569 | Yes |
| rs42041 | 7 | 92246744 | G/C | 0.068559 | 0.009616 | -0.010878 | 0.018930 | 0.004470 | 0.017741 | 0.002308 | 0.011183 | 0.006253 | 0.022496 | -0.005164 | 0.021005 | 50.832 | Yes |
| rs12056672 | 8 | 57177012 | A/G | 0.055769 | 0.010036 | -0.027666 | 0.019981 | 0.011443 | 0.018384 | -0.004700 | 0.011782 | -0.004124 | 0.023909 | 0.011877 | 0.021908 | 30.879 | Yes |
| rs17212354 | 8 | 74097990 | C/T | -0.056936 | 0.012416 | 0.048250 | 0.024248 | 0.056857 | 0.022805 | 0.012308 | 0.014524 | -0.006402 | 0.028970 | -0.017482 | 0.027127 | 21.029 | No |
| rs6470764 | 8 | 130725665 | T/C | -0.053513 | 0.010193 | 0.007093 | 0.020210 | 0.000017 | 0.018917 | 0.005759 | 0.011875 | 0.008314 | 0.024069 | -0.011223 | 0.022466 | 27.562 | No |
| rs733254 | 8 | 135638632 | A/C | -0.046067 | 0.009118 | 0.014804 | 0.018248 | 0.024046 | 0.017110 | 0.000573 | 0.010621 | 0.000624 | 0.021704 | -0.009965 | 0.020306 | 25.526 | No |
| rs11144688 | 9 | 78542286 | A/G | -0.064769 | 0.012761 | 0.015153 | 0.024969 | 0.008357 | 0.023520 | -0.000378 | 0.014816 | 0.013934 | 0.029718 | -0.005235 | 0.027928 | 25.761 | No |
| rs2274692 | 9 | 98224360 | G/C | 0.050500 | 0.008903 | 0.012802 | 0.017848 | -0.029045 | 0.016300 | 0.005031 | 0.010486 | -0.020682 | 0.021355 | 0.000625 | 0.019417 | 32.174 | Yes |
| rs7856267 | 9 | 99131139 | C/T | 0.059198 | 0.010707 | -0.025504 | 0.020968 | 0.000653 | 0.019514 | -0.018078 | 0.012547 | 0.020926 | 0.025087 | 0.000565 | 0.023193 | 30.569 | Yes |
| rs12156470 | 9 | 119150166 | G/T | 0.048958 | 0.010494 | -0.072819 | 0.020528 | -0.007287 | 0.019177 | 0.009878 | 0.012342 | 0.000138 | 0.024639 | -0.011649 | 0.022836 | 21.765 | No |
| rs7466269 | 9 | 133464084 | G/A | -0.043940 | 0.008575 | -0.008515 | 0.017133 | 0.030863 | 0.016120 | 0.013435 | 0.009989 | 0.000590 | 0.020385 | -0.021864 | 0.019096 | 26.257 | No |
| rs7092536 | 10 | 81131332 | C/A | -0.043210 | 0.008685 | 0.026210 | 0.017191 | -0.004988 | 0.015697 | 0.004593 | 0.010206 | -0.002407 | 0.020548 | -0.000090 | 0.018667 | 24.753 | No |
| rs10883103 | 10 | 100220280 | G/A | -0.043356 | 0.008957 | 0.053694 | 0.017822 | 0.017831 | 0.016555 | 0.020108 | 0.010539 | -0.000340 | 0.021344 | -0.039385 | 0.019680 | 23.430 | No |
| rs7952436 | 11 | 67024534 | T/C | -0.136669 | 0.014889 | 0.015404 | 0.029136 | 0.036298 | 0.027368 | -0.002762 | 0.017351 | -0.026196 | 0.034830 | 0.042784 | 0.032600 | 84.258 | Yes |
| rs11049681 | 12 | 28661655 | G/A | -0.054792 | 0.008822 | 0.050591 | 0.017538 | -0.024439 | 0.016504 | 0.019755 | 0.010261 | -0.025152 | 0.020885 | 0.001172 | 0.019585 | 38.574 | Yes |
| rs7959830 | 12 | 66347368 | T/G | -0.065009 | 0.008671 | 0.012622 | 0.017417 | -0.001016 | 0.016030 | -0.005895 | 0.010211 | 0.005185 | 0.020822 | -0.000305 | 0.019047 | 56.209 | Yes |
| rs10748128 | 12 | 69827658 | T/G | 0.040045 | 0.008696 | 0.004144 | 0.017185 | -0.010979 | 0.016188 | -0.006078 | 0.010119 | -0.004782 | 0.020513 | 0.005635 | 0.019249 | 21.206 | No |

**Table S436:** Height $\rightarrow$ BMI (74 SNPs, 30 at the stricter selection threshold) (continued)

| | | | | Exposure | | | | | | Outcome | | | | | | | |
|---|---|---|---|---|---|---|---|---|---|---|---|---|---|---|---|---|---|
| SNP | Chr | Position (bp) | EA/OA | $\hat{\gamma}_o$ | SE | $\hat{\gamma}_f$ | SE | $\hat{\gamma}_m$ | SE | $\hat{\beta}_o$ | SE | $\hat{\beta}_f$ | SE | $\hat{\beta}_m$ | SE | $F$ | Strict |
| rs2072593 | 12 | 93970026 | C/T | 0.056006 | 0.010114 | 0.004051 | 0.020202 | -0.018777 | 0.018881 | 0.009215 | 0.011777 | -0.008932 | 0.024034 | -0.012105 | 0.022385 | 30.664 | Yes |
| rs12829636 | 12 | 94639322 | G/A | 0.085904 | 0.018137 | -0.078389 | 0.035423 | -0.083420 | 0.033679 | -0.003191 | 0.021183 | -0.078794 | 0.042262 | 0.094687 | 0.039929 | 22.433 | No |
| rs10778161 | 12 | 102367384 | G/A | 0.045063 | 0.009394 | -0.016912 | 0.018761 | -0.019555 | 0.017279 | 0.017366 | 0.011067 | -0.024172 | 0.022527 | -0.020497 | 0.020624 | 23.011 | No |
| rs4942901 | 13 | 50548415 | T/C | 0.055032 | 0.009617 | -0.027043 | 0.019577 | 0.003686 | 0.017854 | -0.005123 | 0.011313 | -0.028880 | 0.023481 | 0.030315 | 0.021351 | 32.745 | Yes |
| rs2295164 | 14 | 92450384 | T/C | -0.047776 | 0.008496 | 0.041482 | 0.016798 | -0.001718 | 0.015497 | 0.006693 | 0.010033 | 0.014399 | 0.020178 | -0.017978 | 0.018461 | 31.622 | Yes |
| rs12592845 | 15 | 48684958 | T/C | -0.067784 | 0.014536 | 0.022943 | 0.028821 | 0.039249 | 0.026937 | -0.001175 | 0.016924 | 0.018232 | 0.034290 | -0.012987 | 0.031916 | 21.745 | No |
| rs35874463 | 15 | 67457698 | G/A | 0.080600 | 0.017213 | 0.001369 | 0.035040 | 0.012272 | 0.033075 | -0.014751 | 0.020037 | 0.026382 | 0.041562 | -0.007605 | 0.039096 | 21.926 | No |
| rs5742915 | 15 | 74336633 | C/T | 0.039501 | 0.008262 | -0.007920 | 0.016312 | -0.002092 | 0.015112 | -0.006371 | 0.009639 | -0.015233 | 0.019420 | 0.005950 | 0.017949 | 22.858 | No |
| rs4842838 | 15 | 84582124 | T/G | 0.056720 | 0.008263 | 0.015479 | 0.016357 | -0.026576 | 0.015346 | -0.008834 | 0.009625 | 0.021940 | 0.019488 | -0.019793 | 0.018221 | 47.119 | Yes |
| rs1516796 | 15 | 89353798 | A/C | 0.039288 | 0.008578 | -0.001272 | 0.016858 | -0.009328 | 0.015517 | -0.012003 | 0.010106 | 0.032321 | 0.020206 | -0.021428 | 0.018487 | 20.977 | No |
| rs28407189 | 15 | 89400680 | G/A | -0.138346 | 0.023735 | 0.047370 | 0.048157 | -0.080222 | 0.045666 | 0.083533 | 0.027630 | -0.059697 | 0.057474 | -0.073255 | 0.054158 | 33.975 | Yes |
| rs12148547 | 15 | 89446301 | A/G | -0.047538 | 0.009420 | 0.054422 | 0.018609 | -0.003463 | 0.017088 | 0.003683 | 0.011060 | -0.005435 | 0.022288 | 0.002747 | 0.020363 | 25.467 | No |
| rs2871865 | 15 | 99194896 | G/C | -0.075896 | 0.012901 | 0.012448 | 0.025747 | 0.012762 | 0.023822 | 0.017152 | 0.015048 | -0.031109 | 0.030557 | 0.016084 | 0.028235 | 34.609 | Yes |
| rs72755233 | 15 | 100692953 | A/G | -0.067792 | 0.012990 | 0.013854 | 0.025788 | -0.057035 | 0.024164 | 0.007953 | 0.015131 | 0.019844 | 0.030739 | -0.001647 | 0.028740 | 27.236 | No |
| rs78008686 | 16 | 71455088 | T/C | 0.096667 | 0.019265 | -0.143425 | 0.037455 | -0.004307 | 0.035298 | 0.020447 | 0.022471 | -0.097783 | 0.044585 | 0.033648 | 0.041830 | 25.178 | No |
| rs542939 | 17 | 27889986 | C/T | 0.046985 | 0.008690 | -0.024395 | 0.017121 | -0.006971 | 0.015956 | -0.017237 | 0.010122 | -0.000197 | 0.020434 | 0.028517 | 0.018952 | 29.233 | No |
| rs7405472 | 17 | 43222942 | C/G | -0.044347 | 0.009106 | 0.002892 | 0.018116 | 0.025140 | 0.016732 | 0.013121 | 0.010720 | -0.018367 | 0.021679 | -0.005042 | 0.019920 | 23.718 | No |
| rs9905385 | 17 | 59498250 | G/A | -0.063253 | 0.009021 | 0.017280 | 0.017817 | 0.008655 | 0.016324 | -0.003958 | 0.010620 | 0.044042 | 0.021360 | -0.017072 | 0.019459 | 49.165 | Yes |
| rs2854201 | 17 | 61947754 | A/G | 0.053546 | 0.009413 | -0.002523 | 0.018641 | -0.004038 | 0.017185 | 0.007065 | 0.011057 | -0.031442 | 0.022265 | -0.005560 | 0.020397 | 32.359 | Yes |
| rs35699973 | 18 | 20726731 | A/G | 0.059643 | 0.010361 | -0.014914 | 0.020965 | 0.038472 | 0.019123 | 0.001266 | 0.012134 | 0.000170 | 0.024973 | -0.008839 | 0.022718 | 33.137 | Yes |
| rs6054427 | 20 | 6635266 | A/G | -0.047730 | 0.008766 | 0.028634 | 0.017591 | -0.028130 | 0.016171 | 0.016058 | 0.010336 | -0.013580 | 0.021068 | 0.020414 | 0.019254 | 29.647 | No |
| rs143384 | 20 | 34025756 | G/A | 0.068549 | 0.008393 | 0.024968 | 0.016895 | 0.015584 | 0.015716 | 0.012126 | 0.009771 | 0.025614 | 0.020094 | -0.052177 | 0.018668 | 66.706 | Yes |
| rs3827339 | 22 | 33113688 | C/A | -0.052710 | 0.011359 | 0.030721 | 0.022258 | 0.022464 | 0.020529 | -0.012351 | 0.013337 | 0.018392 | 0.026638 | 0.007142 | 0.024471 | 21.533 | No |
| rs112004665 | 22 | 43637078 | T/C | -0.068016 | 0.013478 | 0.052076 | 0.026973 | 0.074933 | 0.024873 | 0.007416 | 0.015792 | -0.030094 | 0.032116 | 0.017697 | 0.029584 | 25.467 | No |

**Table S437:** Height $\rightarrow$ Cigarettes per day (74 SNPs, 30 at the stricter selection threshold)

| | | | | Exposure | | | | | | Outcome | | | | | | | |
|---|---|---|---|---|---|---|---|---|---|---|---|---|---|---|---|---|---|
| SNP | Chr | Position (bp) | EA/OA | $\hat{\gamma}_o$ | SE | $\hat{\gamma}_f$ | SE | $\hat{\gamma}_m$ | SE | $\hat{\beta}_o$ | SE | $\hat{\beta}_f$ | SE | $\hat{\beta}_m$ | SE | $F$ | Strict |
| rs721651 | 1 | 41563329 | C/A | -0.060690 | 0.010260 | 0.021075 | 0.020269 | 0.009006 | 0.018653 | 0.001442 | 0.022547 | 0.031755 | 0.048827 | -0.063170 | 0.044865 | 34.990 | Yes |
| rs945748 | 1 | 103483514 | T/C | -0.043491 | 0.008968 | 0.032649 | 0.017922 | 0.007728 | 0.016822 | 0.001645 | 0.019597 | -0.000940 | 0.043139 | 0.010527 | 0.040295 | 23.518 | No |
| rs61806196 | 1 | 119439951 | T/C | -0.108824 | 0.023418 | 0.122363 | 0.044189 | 0.012165 | 0.042512 | -0.046152 | 0.051239 | 0.102759 | 0.100860 | 0.013809 | 0.097048 | 21.595 | No |
| rs60077625 | 1 | 172098794 | A/G | 0.042251 | 0.009131 | 0.001804 | 0.017959 | -0.006785 | 0.016514 | -0.032480 | 0.020118 | 0.026182 | 0.043095 | 0.033969 | 0.039184 | 21.411 | No |
| rs12048049 | 1 | 218597297 | G/C | 0.048280 | 0.009447 | 0.001287 | 0.018748 | -0.017350 | 0.017264 | -0.026722 | 0.020920 | -0.041869 | 0.044005 | 0.098799 | 0.040709 | 26.118 | No |
| rs6720580 | 2 | 25270433 | C/T | 0.048594 | 0.008610 | -0.012745 | 0.017340 | -0.013117 | 0.015801 | 0.002971 | 0.019082 | 0.027475 | 0.040316 | -0.043477 | 0.036737 | 31.854 | Yes |
| rs3791679 | 2 | 56096892 | G/A | -0.072348 | 0.009832 | 0.016294 | 0.019742 | -0.021444 | 0.018310 | 0.021534 | 0.021147 | -0.016679 | 0.044737 | -0.021893 | 0.041413 | 54.146 | Yes |
| rs114707893 | 2 | 97566051 | T/C | -0.136710 | 0.026858 | 0.077278 | 0.052821 | 0.043739 | 0.049385 | -0.100891 | 0.057031 | 0.089882 | 0.118850 | 0.098981 | 0.111634 | 25.909 | No |
| rs921968 | 2 | 219272294 | T/G | 0.041795 | 0.008377 | -0.035530 | 0.016719 | 0.006683 | 0.015546 | -0.000119 | 0.018182 | 0.008886 | 0.037978 | -0.006619 | 0.035222 | 24.893 | No |
| rs55733211 | 2 | 220177603 | A/G | -0.156139 | 0.029340 | 0.085349 | 0.058089 | 0.045943 | 0.054644 | 0.080545 | 0.063907 | -0.216165 | 0.131452 | 0.054474 | 0.128810 | 28.321 | No |
| rs34855814 | 2 | 239795107 | T/C | -0.039908 | 0.008320 | 0.040431 | 0.016253 | 0.024668 | 0.015312 | 0.020840 | 0.018142 | -0.033375 | 0.038009 | 0.002092 | 0.035579 | 23.008 | No |
| rs2012641 | 3 | 37945154 | T/C | 0.054520 | 0.011421 | -0.023254 | 0.022455 | -0.060421 | 0.020938 | -0.001878 | 0.024556 | 0.024407 | 0.053684 | -0.022080 | 0.049448 | 22.788 | No |
| rs2564923 | 3 | 53103262 | G/A | -0.042782 | 0.008706 | 0.009493 | 0.017220 | 0.007710 | 0.015770 | 0.014935 | 0.019243 | 0.019895 | 0.040684 | -0.037683 | 0.036564 | 24.148 | No |
| rs6764764 | 3 | 134331167 | T/C | -0.041979 | 0.008785 | 0.006804 | 0.017523 | 0.036372 | 0.016148 | -0.020032 | 0.019454 | -0.003126 | 0.042145 | 0.051873 | 0.038206 | 22.834 | No |
| rs1344672 | 3 | 141125705 | G/C | 0.059563 | 0.008262 | 0.014313 | 0.016500 | 0.033567 | 0.015636 | 0.004864 | 0.017810 | -0.037337 | 0.038566 | 0.040200 | 0.036279 | 51.974 | Yes |
| rs764129 | 3 | 185547917 | T/C | 0.045099 | 0.008705 | -0.031237 | 0.017467 | -0.001044 | 0.015884 | 0.010900 | 0.019441 | -0.026117 | 0.041753 | 0.014209 | 0.037241 | 26.841 | No |
| rs13103931 | 4 | 17892400 | G/T | -0.073771 | 0.012267 | -0.018240 | 0.024278 | -0.002452 | 0.022291 | 0.021054 | 0.026920 | -0.015385 | 0.056432 | -0.010970 | 0.051671 | 36.166 | Yes |
| rs17720753 | 4 | 145578667 | C/T | 0.053938 | 0.008346 | -0.001731 | 0.016435 | 0.000215 | 0.015435 | 0.009189 | 0.017950 | -0.003945 | 0.038636 | -0.001962 | 0.036078 | 41.767 | Yes |
| rs35568075 | 4 | 172998242 | G/A | -0.040303 | 0.008647 | 0.017321 | 0.017268 | 0.055976 | 0.015902 | -0.002080 | 0.019126 | -0.024618 | 0.040825 | 0.029448 | 0.037752 | 21.724 | No |
| rs3846512 | 5 | 55022038 | C/T | -0.045433 | 0.008757 | 0.016547 | 0.017284 | 0.009777 | 0.015852 | 0.008756 | 0.019351 | 0.012281 | 0.040921 | -0.023577 | 0.036555 | 26.917 | No |
| rs4916664 | 5 | 88306561 | T/C | -0.043319 | 0.008566 | 0.013542 | 0.016923 | 0.014648 | 0.015502 | 0.003479 | 0.018940 | 0.021253 | 0.040133 | -0.018946 | 0.036761 | 25.574 | No |
| rs74528835 | 5 | 122028219 | G/A | -0.097937 | 0.021368 | 0.043307 | 0.042596 | 0.118188 | 0.041032 | 0.004380 | 0.046459 | -0.019922 | 0.095499 | 0.038149 | 0.092799 | 21.007 | No |
| rs56083751 | 5 | 131664638 | A/T | 0.039877 | 0.008583 | -0.001561 | 0.016903 | -0.003583 | 0.015535 | 0.021140 | 0.019088 | -0.072591 | 0.039880 | 0.023604 | 0.036107 | 21.586 | No |
| rs888678 | 5 | 134409321 | A/G | -0.039791 | 0.008438 | 0.025467 | 0.016690 | 0.008320 | 0.015667 | -0.011984 | 0.018217 | 0.052591 | 0.039103 | -0.028372 | 0.036055 | 22.238 | No |
| rs12198986 | 6 | 7720059 | A/G | 0.050642 | 0.008236 | -0.015788 | 0.016384 | 0.010015 | 0.015301 | -0.005751 | 0.017720 | 0.055596 | 0.038350 | -0.039702 | 0.035564 | 37.808 | Yes |

**Table S437:** Height → Cigarettes per day (74 SNPs, 30 at the stricter selection threshold) (continued)

| | | | | Exposure | | | | | | Outcome | | | | | | | |
|---|---|---|---|---|---|---|---|---|---|---|---|---|---|---|---|---|---|
| SNP | Chr | Position (bp) | EA/OA | $\hat{\gamma}_o$ | SE | $\hat{\gamma}_f$ | SE | $\hat{\gamma}_m$ | SE | $\hat{\beta}_o$ | SE | $\hat{\beta}_f$ | SE | $\hat{\beta}_m$ | SE | $F$ | Strict |
| rs41271299 | 6 | 19839415 | T/C | 0.118654 | 0.018661 | 0.001657 | 0.036630 | 0.023292 | 0.034846 | 0.024153 | 0.041227 | -0.049714 | 0.087219 | 0.007466 | 0.083141 | 40.429 | Yes |
| rs7766641 | 6 | 26184102 | A/G | -0.060900 | 0.009435 | -0.030328 | 0.018715 | 0.025731 | 0.017390 | -0.027817 | 0.020308 | -0.003570 | 0.043132 | 0.016318 | 0.039956 | 41.663 | Yes |
| rs2736171 | 6 | 31595487 | G/A | -0.044327 | 0.008623 | 0.034145 | 0.017312 | -0.026108 | 0.016122 | -0.025203 | 0.018842 | -0.008819 | 0.041505 | 0.059976 | 0.038636 | 26.425 | No |
| rs34942621 | 6 | 33646861 | T/C | -0.064512 | 0.012255 | 0.038371 | 0.024579 | 0.055010 | 0.022921 | 0.010268 | 0.026535 | -0.032578 | 0.058426 | 0.028562 | 0.053881 | 27.711 | No |
| rs2797964 | 6 | 34185755 | T/C | -0.092294 | 0.014724 | 0.031515 | 0.029688 | -0.030223 | 0.027123 | 0.019881 | 0.031908 | -0.036632 | 0.067223 | -0.014101 | 0.060245 | 39.291 | Yes |
| rs9401883 | 6 | 126797111 | G/A | 0.040676 | 0.008526 | -0.012483 | 0.017064 | 0.030332 | 0.015634 | 0.012176 | 0.018770 | 0.013112 | 0.040019 | -0.043915 | 0.036507 | 22.761 | No |
| rs6570507 | 6 | 142679572 | A/G | -0.051327 | 0.009060 | -0.051904 | 0.017839 | 0.035117 | 0.016768 | -0.002777 | 0.019587 | 0.012151 | 0.041709 | -0.000734 | 0.039228 | 32.095 | Yes |
| rs798497 | 7 | 2795957 | G/A | -0.050050 | 0.008864 | -0.022422 | 0.017634 | -0.003661 | 0.016585 | 0.001493 | 0.019290 | -0.054825 | 0.041662 | 0.055652 | 0.039163 | 31.882 | Yes |
| rs520161 | 7 | 28210660 | C/T | -0.051040 | 0.009084 | 0.008804 | 0.018014 | -0.009387 | 0.016961 | -0.007131 | 0.019607 | 0.016064 | 0.042008 | -0.008379 | 0.039191 | 31.569 | Yes |
| rs42041 | 7 | 92246744 | G/C | 0.068559 | 0.009616 | -0.010878 | 0.018930 | 0.004470 | 0.017741 | 0.026053 | 0.020899 | 0.004810 | 0.044007 | -0.045297 | 0.041008 | 50.832 | Yes |
| rs12056672 | 8 | 57177012 | A/G | 0.055769 | 0.010036 | -0.027666 | 0.019981 | 0.011443 | 0.018384 | -0.023742 | 0.021973 | 0.024323 | 0.047280 | 0.024015 | 0.043545 | 30.879 | Yes |
| rs17212354 | 8 | 74097990 | C/T | -0.056936 | 0.012416 | 0.048250 | 0.024248 | 0.056857 | 0.022805 | -0.042481 | 0.026910 | 0.018694 | 0.055725 | 0.075161 | 0.052222 | 21.029 | No |
| rs6470764 | 8 | 130725665 | T/C | -0.053513 | 0.010193 | 0.007093 | 0.020210 | 0.000017 | 0.018917 | -0.022623 | 0.021992 | 0.012211 | 0.048280 | 0.028984 | 0.045421 | 27.562 | No |
| rs733254 | 8 | 135638632 | A/C | -0.046067 | 0.009118 | 0.014804 | 0.018248 | 0.024046 | 0.017110 | -0.027927 | 0.019690 | 0.054659 | 0.042286 | 0.010669 | 0.039146 | 25.526 | No |
| rs11144688 | 9 | 78542286 | A/G | -0.064769 | 0.012761 | 0.015153 | 0.024969 | 0.008357 | 0.023520 | -0.004254 | 0.027316 | 0.020058 | 0.057872 | -0.013080 | 0.053883 | 25.761 | No |
| rs2274692 | 9 | 98224360 | G/C | 0.050500 | 0.008903 | 0.012802 | 0.017848 | -0.029045 | 0.016300 | 0.020423 | 0.019562 | 0.001036 | 0.042528 | -0.049041 | 0.038824 | 32.174 | Yes |
| rs7856267 | 9 | 99131139 | C/T | 0.059198 | 0.010707 | -0.025504 | 0.020968 | 0.000653 | 0.019514 | 0.009528 | 0.023421 | -0.019586 | 0.048247 | -0.014636 | 0.044279 | 30.569 | Yes |
| rs12156470 | 9 | 119150166 | G/T | 0.048958 | 0.010494 | -0.072819 | 0.020528 | -0.007287 | 0.019177 | 0.002180 | 0.023267 | 0.006826 | 0.048230 | 0.000270 | 0.044905 | 21.765 | No |
| rs7466269 | 9 | 133464084 | G/A | -0.043940 | 0.008575 | -0.008515 | 0.017133 | 0.030863 | 0.016120 | -0.001393 | 0.018678 | 0.033944 | 0.040584 | -0.040740 | 0.038074 | 26.257 | No |
| rs7092536 | 10 | 81131332 | C/A | -0.043210 | 0.008685 | 0.026210 | 0.017191 | -0.004988 | 0.015697 | -0.003908 | 0.018970 | 0.025010 | 0.040287 | -0.031640 | 0.036360 | 24.753 | No |
| rs10883103 | 10 | 100220280 | G/A | -0.043356 | 0.008957 | 0.053694 | 0.017822 | 0.017831 | 0.016555 | -0.022478 | 0.019711 | 0.068914 | 0.041256 | -0.027839 | 0.038141 | 23.430 | No |
| rs7952436 | 11 | 67024534 | T/C | -0.136669 | 0.014889 | 0.015404 | 0.029136 | 0.036298 | 0.027368 | 0.038559 | 0.032034 | -0.080289 | 0.066777 | -0.002176 | 0.063113 | 84.258 | Yes |
| rs11049681 | 12 | 28661655 | G/A | -0.054792 | 0.008822 | 0.050591 | 0.017538 | -0.024439 | 0.016504 | 0.007547 | 0.019115 | -0.071378 | 0.040500 | 0.059778 | 0.038147 | 38.574 | Yes |
| rs7959830 | 12 | 66347368 | T/G | -0.065009 | 0.008671 | 0.012622 | 0.017417 | -0.001016 | 0.016030 | -0.009675 | 0.019148 | 0.015394 | 0.041858 | 0.005460 | 0.038289 | 56.209 | Yes |
| rs10748128 | 12 | 69827658 | T/G | 0.040045 | 0.008696 | 0.004144 | 0.017185 | -0.010979 | 0.016188 | -0.006295 | 0.019070 | -0.015937 | 0.039826 | 0.029450 | 0.037256 | 21.206 | No |

**Table S437:** Height $\rightarrow$ Cigarettes per day (74 SNPs, 30 at the stricter selection threshold) (continued)

| | | | | Exposure | | | | | | Outcome | | | | | | | |
|---|---|---|---|---|---|---|---|---|---|---|---|---|---|---|---|---|---|
| SNP | Chr | Position (bp) | EA/OA | $\hat{\gamma}_o$ | SE | $\hat{\gamma}_f$ | SE | $\hat{\gamma}_m$ | SE | $\hat{\beta}_o$ | SE | $\hat{\beta}_f$ | SE | $\hat{\beta}_m$ | SE | $F$ | Strict |
| rs2072593 | 12 | 93970026 | C/T | 0.056006 | 0.010114 | 0.004051 | 0.020202 | -0.018777 | 0.018881 | 0.030191 | 0.022466 | 0.012595 | 0.049220 | -0.071160 | 0.045393 | 30.664 | Yes |
| rs12829636 | 12 | 94639322 | G/A | 0.085904 | 0.018137 | -0.078389 | 0.035423 | -0.083420 | 0.033679 | -0.084947 | 0.039734 | 0.070340 | 0.080969 | 0.144565 | 0.077188 | 22.433 | No |
| rs10778161 | 12 | 102367384 | G/A | 0.045063 | 0.009394 | -0.016912 | 0.018761 | -0.019555 | 0.017279 | 0.004137 | 0.020946 | -0.053300 | 0.044413 | 0.043922 | 0.041010 | 23.011 | No |
| rs4942901 | 13 | 50548415 | T/C | 0.055032 | 0.009617 | -0.027043 | 0.019577 | 0.003686 | 0.017854 | 0.036476 | 0.020957 | -0.067238 | 0.045192 | -0.009895 | 0.041785 | 32.745 | Yes |
| rs2295164 | 14 | 92450384 | T/C | -0.047776 | 0.008496 | 0.041482 | 0.016798 | -0.001718 | 0.015497 | 0.020730 | 0.018955 | -0.039525 | 0.039997 | 0.009292 | 0.036283 | 31.622 | Yes |
| rs12592845 | 15 | 48684958 | T/C | -0.067784 | 0.014536 | 0.022943 | 0.028821 | 0.039249 | 0.026937 | -0.001356 | 0.031389 | 0.081597 | 0.068180 | -0.094082 | 0.063234 | 21.745 | No |
| rs35874463 | 15 | 67457698 | G/A | 0.080600 | 0.017213 | 0.001369 | 0.035040 | 0.012272 | 0.033075 | -0.100730 | 0.037280 | 0.176945 | 0.080776 | 0.018731 | 0.077884 | 21.926 | No |
| rs5742915 | 15 | 74336633 | C/T | 0.039501 | 0.008262 | -0.007920 | 0.016312 | -0.002092 | 0.015112 | 0.004741 | 0.017952 | 0.019547 | 0.038127 | -0.033877 | 0.035693 | 22.858 | No |
| rs4842838 | 15 | 84582124 | T/G | 0.056720 | 0.008263 | 0.015479 | 0.016357 | -0.026576 | 0.015346 | 0.011973 | 0.018035 | -0.044955 | 0.038961 | 0.032511 | 0.036224 | 47.119 | Yes |
| rs1516796 | 15 | 89353798 | A/C | 0.039288 | 0.008578 | -0.001272 | 0.016858 | -0.009328 | 0.015517 | -0.019462 | 0.019079 | 0.006748 | 0.040275 | 0.026262 | 0.037107 | 20.977 | No |
| rs28407189 | 15 | 89400680 | G/A | -0.138346 | 0.023735 | 0.047370 | 0.048157 | -0.080222 | 0.045666 | -0.011708 | 0.051787 | -0.100878 | 0.114267 | 0.101130 | 0.109981 | 33.975 | Yes |
| rs12148547 | 15 | 89446301 | A/G | -0.047538 | 0.009420 | 0.054422 | 0.018609 | -0.003463 | 0.017088 | -0.002294 | 0.020990 | -0.019470 | 0.045669 | 0.022586 | 0.041605 | 25.467 | No |
| rs2871865 | 15 | 99194896 | G/C | -0.075896 | 0.012901 | 0.012448 | 0.025747 | 0.012762 | 0.023822 | 0.045834 | 0.028165 | -0.027270 | 0.059693 | -0.049908 | 0.055309 | 34.609 | Yes |
| rs72755233 | 15 | 100692953 | A/G | -0.067792 | 0.012990 | 0.013854 | 0.025788 | -0.057035 | 0.024164 | 0.007227 | 0.028649 | -0.030733 | 0.062842 | 0.018263 | 0.058889 | 27.236 | No |
| rs78008686 | 16 | 71455088 | T/C | 0.096667 | 0.019265 | -0.143425 | 0.037455 | -0.004307 | 0.035298 | -0.001089 | 0.042640 | -0.119233 | 0.090686 | 0.105054 | 0.083191 | 25.178 | No |
| rs542939 | 17 | 27889986 | C/T | 0.046985 | 0.008690 | -0.024395 | 0.017121 | -0.006971 | 0.015956 | -0.005571 | 0.018903 | 0.001997 | 0.040168 | -0.002052 | 0.037086 | 29.233 | No |
| rs7405472 | 17 | 43222942 | C/G | -0.044347 | 0.009106 | 0.002892 | 0.018116 | 0.025140 | 0.016732 | 0.033262 | 0.020053 | -0.082200 | 0.043074 | 0.026201 | 0.039536 | 23.718 | No |
| rs9905385 | 17 | 59498250 | G/A | -0.063253 | 0.009021 | 0.017280 | 0.017817 | 0.008655 | 0.016324 | 0.018845 | 0.020000 | 0.026756 | 0.042121 | -0.061292 | 0.037917 | 49.165 | Yes |
| rs2854201 | 17 | 61947754 | A/G | 0.053546 | 0.009413 | -0.002523 | 0.018641 | -0.004038 | 0.017185 | 0.019561 | 0.020637 | 0.020971 | 0.043707 | -0.059941 | 0.039781 | 32.359 | Yes |
| rs35699973 | 18 | 20726731 | A/G | 0.059643 | 0.010361 | -0.014914 | 0.020965 | 0.038472 | 0.019123 | -0.025919 | 0.022837 | 0.029600 | 0.050153 | 0.040951 | 0.045717 | 33.137 | Yes |
| rs6054427 | 20 | 6635266 | A/G | -0.047730 | 0.008766 | 0.028634 | 0.017591 | -0.028130 | 0.016171 | 0.009718 | 0.019513 | -0.014311 | 0.042210 | -0.005193 | 0.038652 | 29.647 | No |
| rs143384 | 20 | 34025756 | G/A | 0.068549 | 0.008393 | 0.024968 | 0.016895 | 0.015584 | 0.015716 | -0.011233 | 0.018238 | 0.037515 | 0.039395 | -0.004780 | 0.036358 | 66.706 | Yes |
| rs3827339 | 22 | 33113688 | C/A | -0.052710 | 0.011359 | 0.030721 | 0.022258 | 0.022464 | 0.020529 | -0.024432 | 0.025024 | 0.080762 | 0.052509 | -0.015005 | 0.048048 | 21.533 | No |
| rs112004665 | 22 | 43637078 | T/C | -0.068016 | 0.013478 | 0.052076 | 0.026973 | 0.074933 | 0.024873 | 0.018652 | 0.029766 | -0.139291 | 0.063005 | 0.095556 | 0.058334 | 25.467 | No |

**Table S438:** Height $\rightarrow$ Cognitive performance (74 SNPs, 30 at the stricter selection threshold)

| | | | | Exposure | | | | | | Outcome | | | | | | | |
|---|---|---|---|---|---|---|---|---|---|---|---|---|---|---|---|---|---|
| SNP | Chr | Position (bp) | EA/OA | $\hat{\gamma}_o$ | SE | $\hat{\gamma}_f$ | SE | $\hat{\gamma}_m$ | SE | $\hat{\beta}_o$ | SE | $\hat{\beta}_f$ | SE | $\hat{\beta}_m$ | SE | $F$ | Strict |
| rs721651 | 1 | 41563329 | C/A | -0.060690 | 0.010260 | 0.021075 | 0.020269 | 0.009006 | 0.018653 | -0.027932 | 0.019329 | 0.016403 | 0.038320 | 0.038928 | 0.035420 | 34.990 | Yes |
| rs945748 | 1 | 103483514 | T/C | -0.043491 | 0.008968 | 0.032649 | 0.017922 | 0.007728 | 0.016822 | -0.007177 | 0.017001 | -0.031315 | 0.034001 | 0.032488 | 0.031970 | 23.518 | No |
| rs61806196 | 1 | 119439951 | T/C | -0.108824 | 0.023418 | 0.122363 | 0.044189 | 0.012165 | 0.042512 | -0.035309 | 0.044832 | 0.076033 | 0.087448 | -0.016947 | 0.083713 | 21.595 | No |
| rs60077625 | 1 | 172098794 | A/G | 0.042251 | 0.009131 | 0.001804 | 0.017959 | -0.006785 | 0.016514 | 0.000371 | 0.017539 | -0.008942 | 0.033969 | 0.008079 | 0.031060 | 21.411 | No |
| rs12048049 | 1 | 218597297 | G/C | 0.048280 | 0.009447 | 0.001287 | 0.018748 | -0.017350 | 0.017264 | 0.022523 | 0.018064 | -0.023928 | 0.035647 | -0.012170 | 0.032611 | 26.118 | No |
| rs6720580 | 2 | 25270433 | C/T | 0.048594 | 0.008610 | -0.012745 | 0.017340 | -0.013117 | 0.015801 | -0.010945 | 0.016358 | -0.003126 | 0.032655 | -0.000277 | 0.029815 | 31.854 | Yes |
| rs3791679 | 2 | 56096892 | G/A | -0.072348 | 0.009832 | 0.016294 | 0.019742 | -0.021444 | 0.018310 | 0.002844 | 0.018275 | 0.043994 | 0.036906 | -0.056620 | 0.034384 | 54.146 | Yes |
| rs114707893 | 2 | 97566051 | T/C | -0.136710 | 0.026858 | 0.077278 | 0.052821 | 0.043739 | 0.049385 | -0.014668 | 0.050839 | -0.142336 | 0.098703 | 0.140325 | 0.093509 | 25.909 | No |
| rs921968 | 2 | 219272294 | T/G | 0.041795 | 0.008377 | -0.035530 | 0.016719 | 0.006683 | 0.015546 | 0.012593 | 0.015778 | -0.018448 | 0.031379 | -0.000986 | 0.029282 | 24.893 | No |
| rs55733211 | 2 | 220177603 | A/G | -0.156139 | 0.029340 | 0.085349 | 0.058089 | 0.045943 | 0.054644 | 0.027344 | 0.055086 | -0.041219 | 0.112553 | -0.040245 | 0.109015 | 28.321 | No |
| rs34855814 | 2 | 239795107 | T/C | -0.039908 | 0.008320 | 0.040431 | 0.016253 | 0.024668 | 0.015312 | -0.007796 | 0.015728 | 0.021314 | 0.031034 | -0.005375 | 0.029293 | 23.008 | No |
| rs2012641 | 3 | 37945154 | T/C | 0.054520 | 0.011421 | -0.023254 | 0.022455 | -0.060421 | 0.020938 | 0.039108 | 0.021374 | 0.006051 | 0.041193 | -0.075099 | 0.038649 | 22.788 | No |
| rs2564923 | 3 | 53103262 | G/A | -0.042782 | 0.008706 | 0.009493 | 0.017220 | 0.007710 | 0.015770 | 0.007972 | 0.016562 | 0.042548 | 0.032576 | -0.070535 | 0.029779 | 24.148 | No |
| rs6764764 | 3 | 134331167 | T/C | -0.041979 | 0.008785 | 0.006804 | 0.017523 | 0.036372 | 0.016148 | -0.009209 | 0.016716 | 0.045859 | 0.032862 | -0.027822 | 0.030395 | 22.834 | No |
| rs1344672 | 3 | 141125705 | G/C | 0.059563 | 0.008262 | 0.014313 | 0.016500 | 0.033567 | 0.015636 | -0.015319 | 0.015464 | 0.052984 | 0.031208 | -0.017910 | 0.029685 | 51.974 | Yes |
| rs764129 | 3 | 185547917 | T/C | 0.045099 | 0.008705 | -0.031237 | 0.017467 | -0.001044 | 0.015884 | 0.009958 | 0.016395 | -0.012583 | 0.032717 | -0.014410 | 0.029903 | 26.841 | No |
| rs13103931 | 4 | 17892400 | G/T | -0.073771 | 0.012267 | -0.018240 | 0.024278 | -0.002452 | 0.022291 | 0.000381 | 0.023667 | -0.120341 | 0.045572 | 0.065831 | 0.042153 | 36.166 | Yes |
| rs17720753 | 4 | 145578667 | C/T | 0.053938 | 0.008346 | -0.001731 | 0.016435 | 0.000215 | 0.015435 | 0.007631 | 0.015766 | -0.005893 | 0.031534 | -0.007558 | 0.029398 | 41.767 | Yes |
| rs35568075 | 4 | 172998242 | G/A | -0.040303 | 0.008647 | 0.017321 | 0.017268 | 0.055976 | 0.015902 | 0.000098 | 0.016481 | 0.044901 | 0.032354 | -0.048467 | 0.030119 | 21.724 | No |
| rs3846512 | 5 | 55022038 | C/T | -0.045433 | 0.008757 | 0.016547 | 0.017284 | 0.009777 | 0.015852 | -0.002783 | 0.016586 | 0.014172 | 0.032429 | -0.016368 | 0.029974 | 26.917 | No |
| rs4916664 | 5 | 88306561 | T/C | -0.043319 | 0.008566 | 0.013542 | 0.016923 | 0.014648 | 0.015502 | -0.016529 | 0.016386 | 0.022992 | 0.031977 | 0.009540 | 0.029071 | 25.574 | No |
| rs74528835 | 5 | 122028219 | G/A | -0.097937 | 0.021368 | 0.043307 | 0.042596 | 0.118188 | 0.041032 | -0.065183 | 0.039578 | 0.165722 | 0.080271 | -0.031557 | 0.076869 | 21.007 | No |
| rs56083751 | 5 | 131664638 | A/T | 0.039877 | 0.008583 | -0.001561 | 0.016903 | -0.003583 | 0.015535 | 0.032726 | 0.016300 | 0.008864 | 0.032183 | -0.086417 | 0.029632 | 21.586 | No |
| rs888678 | 5 | 134409321 | A/G | -0.039791 | 0.008438 | 0.025467 | 0.016690 | 0.008320 | 0.015667 | 0.003356 | 0.015940 | -0.002632 | 0.031191 | -0.009687 | 0.029654 | 22.238 | No |
| rs12198986 | 6 | 7720059 | A/G | 0.050642 | 0.008236 | -0.015788 | 0.016384 | 0.010015 | 0.015301 | 0.022004 | 0.015393 | 0.002493 | 0.030563 | -0.036610 | 0.028725 | 37.808 | Yes |

**Table S438:** Height $\rightarrow$ Cognitive performance (74 SNPs, 30 at the stricter selection threshold) (continued)

| | | | | Exposure | | | | | | Outcome | | | | | | | |
|---|---|---|---|---|---|---|---|---|---|---|---|---|---|---|---|---|---|
| SNP | Chr | Position (bp) | EA/OA | $\hat{\gamma}_o$ | SE | $\hat{\gamma}_f$ | SE | $\hat{\gamma}_m$ | SE | $\hat{\beta}_o$ | SE | $\hat{\beta}_f$ | SE | $\hat{\beta}_m$ | SE | $F$ | Strict |
| rs41271299 | 6 | 19839415 | T/C | 0.118654 | 0.018661 | 0.001657 | 0.036630 | 0.023292 | 0.034846 | 0.013783 | 0.035110 | 0.044343 | 0.069927 | -0.049831 | 0.066780 | 40.429 | Yes |
| rs7766641 | 6 | 26184102 | A/G | -0.060900 | 0.009435 | -0.030328 | 0.018715 | 0.025731 | 0.017390 | -0.037349 | 0.017734 | 0.046316 | 0.035090 | 0.029885 | 0.032566 | 41.663 | Yes |
| rs2736171 | 6 | 31595487 | G/A | -0.044327 | 0.008623 | 0.034145 | 0.017312 | -0.026108 | 0.016122 | -0.019281 | 0.016345 | 0.023048 | 0.032541 | -0.010259 | 0.030260 | 26.425 | No |
| rs34942621 | 6 | 33646861 | T/C | -0.064512 | 0.012255 | 0.038371 | 0.024579 | 0.055010 | 0.022921 | 0.008958 | 0.022731 | -0.028968 | 0.045308 | 0.003303 | 0.042406 | 27.711 | No |
| rs2797964 | 6 | 34185755 | T/C | -0.092294 | 0.014724 | 0.031515 | 0.029688 | -0.030223 | 0.027123 | 0.002826 | 0.027569 | -0.074888 | 0.055326 | 0.064307 | 0.051453 | 39.291 | Yes |
| rs9401883 | 6 | 126797111 | G/A | 0.040676 | 0.008526 | -0.012483 | 0.017064 | 0.030332 | 0.015634 | 0.007252 | 0.016252 | 0.062001 | 0.032431 | -0.046421 | 0.029910 | 22.761 | No |
| rs6570507 | 6 | 142679572 | A/G | -0.051327 | 0.009060 | -0.051904 | 0.017839 | 0.035117 | 0.016768 | -0.017716 | 0.016980 | 0.015241 | 0.033547 | 0.017916 | 0.031778 | 32.095 | Yes |
| rs798497 | 7 | 2795957 | G/A | -0.050050 | 0.008864 | -0.022422 | 0.017634 | -0.003661 | 0.016585 | 0.022071 | 0.016784 | -0.016707 | 0.033490 | -0.031693 | 0.031406 | 31.882 | Yes |
| rs520161 | 7 | 28210660 | C/T | -0.051040 | 0.009084 | 0.008804 | 0.018014 | -0.009387 | 0.016961 | -0.038346 | 0.016989 | 0.058261 | 0.034144 | 0.016341 | 0.032076 | 31.569 | Yes |
| rs42041 | 7 | 92246744 | G/C | 0.068559 | 0.009616 | -0.010878 | 0.018930 | 0.004470 | 0.017741 | -0.039389 | 0.018001 | 0.068293 | 0.035568 | -0.002429 | 0.033583 | 50.832 | Yes |
| rs12056672 | 8 | 57177012 | A/G | 0.055769 | 0.010036 | -0.027666 | 0.019981 | 0.011443 | 0.018384 | -0.043831 | 0.019063 | 0.085304 | 0.037999 | -0.000579 | 0.035365 | 30.879 | Yes |
| rs17212354 | 8 | 74097990 | C/T | -0.056936 | 0.012416 | 0.048250 | 0.024248 | 0.056857 | 0.022805 | -0.018729 | 0.023515 | -0.025276 | 0.046939 | 0.077363 | 0.044598 | 21.029 | No |
| rs6470764 | 8 | 130725665 | T/C | -0.053513 | 0.010193 | 0.007093 | 0.020210 | 0.000017 | 0.018917 | -0.011865 | 0.019078 | 0.015943 | 0.038498 | -0.003208 | 0.036282 | 27.562 | No |
| rs733254 | 8 | 135638632 | A/C | -0.046067 | 0.009118 | 0.014804 | 0.018248 | 0.024046 | 0.017110 | -0.000832 | 0.017074 | 0.010296 | 0.034423 | -0.002462 | 0.032477 | 25.526 | No |
| rs11144688 | 9 | 78542286 | A/G | -0.064769 | 0.012761 | 0.015153 | 0.024969 | 0.008357 | 0.023520 | -0.020449 | 0.023943 | 0.010829 | 0.046238 | 0.016779 | 0.043468 | 25.761 | No |
| rs2274692 | 9 | 98224360 | G/C | 0.050500 | 0.008903 | 0.012802 | 0.017848 | -0.029045 | 0.016300 | 0.047402 | 0.016906 | 0.012640 | 0.034256 | -0.070616 | 0.031254 | 32.174 | Yes |
| rs7856267 | 9 | 99131139 | C/T | 0.059198 | 0.010707 | -0.025504 | 0.020968 | 0.000653 | 0.019514 | 0.006678 | 0.020300 | 0.053164 | 0.039336 | -0.034869 | 0.037023 | 30.569 | Yes |
| rs12156470 | 9 | 119150166 | G/T | 0.048958 | 0.010494 | -0.072819 | 0.020528 | -0.007287 | 0.019177 | 0.027443 | 0.020061 | -0.015917 | 0.039905 | -0.031869 | 0.037282 | 21.765 | No |
| rs7466269 | 9 | 133464084 | G/A | -0.043940 | 0.008575 | -0.008515 | 0.017133 | 0.030863 | 0.016120 | 0.009873 | 0.016030 | -0.022426 | 0.032367 | 0.002434 | 0.030554 | 26.257 | No |
| rs7092536 | 10 | 81131332 | C/A | -0.043210 | 0.008685 | 0.026210 | 0.017191 | -0.004988 | 0.015697 | -0.013200 | 0.016545 | 0.019407 | 0.032460 | 0.017370 | 0.029834 | 24.753 | No |
| rs10883103 | 10 | 100220280 | G/A | -0.043356 | 0.008957 | 0.053694 | 0.017822 | 0.017831 | 0.016555 | -0.023654 | 0.017038 | 0.025995 | 0.033390 | 0.015813 | 0.031317 | 23.430 | No |
| rs7952436 | 11 | 67024534 | T/C | -0.136669 | 0.014889 | 0.015404 | 0.029136 | 0.036298 | 0.027368 | 0.044124 | 0.027612 | -0.042544 | 0.053604 | -0.047611 | 0.051639 | 84.258 | Yes |
| rs11049681 | 12 | 28661655 | G/A | -0.054792 | 0.008822 | 0.050591 | 0.017538 | -0.024439 | 0.016504 | -0.013172 | 0.016563 | 0.001188 | 0.032670 | 0.023680 | 0.030843 | 38.574 | Yes |
| rs7959830 | 12 | 66347368 | T/G | -0.065009 | 0.008671 | 0.012622 | 0.017417 | -0.001016 | 0.016030 | -0.027926 | 0.016618 | 0.024059 | 0.033254 | 0.023576 | 0.030723 | 56.209 | Yes |
| rs10748128 | 12 | 69827658 | T/G | 0.040045 | 0.008696 | 0.004144 | 0.017185 | -0.010979 | 0.016188 | -0.002598 | 0.016408 | -0.042137 | 0.032644 | 0.056724 | 0.030910 | 21.206 | No |

**Table S438:** Height $\rightarrow$ Cognitive performance (74 SNPs, 30 at the stricter selection threshold) (continued)

| | | | | Exposure | | | | | | Outcome | | | | | | | |
|---|---|---|---|---|---|---|---|---|---|---|---|---|---|---|---|---|---|
| SNP | Chr | Position (bp) | EA/OA | $\hat{\gamma}_o$ | SE | $\hat{\gamma}_f$ | SE | $\hat{\gamma}_m$ | SE | $\hat{\beta}_o$ | SE | $\hat{\beta}_f$ | SE | $\hat{\beta}_m$ | SE | $F$ | Strict |
| rs2072593 | 12 | 93970026 | C/T | 0.056006 | 0.010114 | 0.004051 | 0.020202 | -0.018777 | 0.018881 | -0.000944 | 0.019168 | 0.027705 | 0.038268 | -0.023186 | 0.036095 | 30.664 | Yes |
| rs12829636 | 12 | 94639322 | G/A | 0.085904 | 0.018137 | -0.078389 | 0.035423 | -0.083420 | 0.033679 | 0.009659 | 0.033210 | -0.100138 | 0.065145 | 0.091176 | 0.061198 | 22.433 | No |
| rs10778161 | 12 | 102367384 | G/A | 0.045063 | 0.009394 | -0.016912 | 0.018761 | -0.019555 | 0.017279 | 0.009791 | 0.017899 | 0.012311 | 0.035625 | -0.035915 | 0.032848 | 23.011 | No |
| rs4942901 | 13 | 50548415 | T/C | 0.055032 | 0.009617 | -0.027043 | 0.019577 | 0.003686 | 0.017854 | 0.019285 | 0.018272 | 0.004641 | 0.037363 | -0.014658 | 0.034019 | 32.745 | Yes |
| rs2295164 | 14 | 92450384 | T/C | -0.047776 | 0.008496 | 0.041482 | 0.016798 | -0.001718 | 0.015497 | 0.004778 | 0.016170 | 0.019679 | 0.031615 | -0.033132 | 0.029155 | 31.622 | Yes |
| rs12592845 | 15 | 48684958 | T/C | -0.067784 | 0.014536 | 0.022943 | 0.028821 | 0.039249 | 0.026937 | -0.007396 | 0.027400 | 0.030306 | 0.054516 | -0.037549 | 0.051057 | 21.745 | No |
| rs35874463 | 15 | 67457698 | G/A | 0.080600 | 0.017213 | 0.001369 | 0.035040 | 0.012272 | 0.033075 | 0.009631 | 0.032522 | -0.024060 | 0.064556 | 0.043807 | 0.061750 | 21.926 | No |
| rs5742915 | 15 | 74336633 | C/T | 0.039501 | 0.008262 | -0.007920 | 0.016312 | -0.002092 | 0.015112 | -0.006031 | 0.015528 | 0.006218 | 0.031005 | -0.002565 | 0.028835 | 22.858 | No |
| rs4842838 | 15 | 84582124 | T/G | 0.056720 | 0.008263 | 0.015479 | 0.016357 | -0.026576 | 0.015346 | 0.009949 | 0.015518 | -0.009041 | 0.030687 | 0.006618 | 0.028990 | 47.119 | Yes |
| rs1516796 | 15 | 89353798 | A/C | 0.039288 | 0.008578 | -0.001272 | 0.016858 | -0.009328 | 0.015517 | 0.036840 | 0.016282 | -0.070680 | 0.031397 | 0.002110 | 0.029484 | 20.977 | No |
| rs28407189 | 15 | 89400680 | G/A | -0.138346 | 0.023735 | 0.047370 | 0.048157 | -0.080222 | 0.045666 | 0.044849 | 0.045319 | -0.031755 | 0.090897 | -0.010354 | 0.085079 | 33.975 | Yes |
| rs12148547 | 15 | 89446301 | A/G | -0.047538 | 0.009420 | 0.054422 | 0.018609 | -0.003463 | 0.017088 | -0.022522 | 0.017742 | 0.064059 | 0.035175 | -0.021659 | 0.032359 | 25.467 | No |
| rs2871865 | 15 | 99194896 | G/C | -0.075896 | 0.012901 | 0.012448 | 0.025747 | 0.012762 | 0.023822 | -0.038392 | 0.024115 | 0.020503 | 0.049160 | 0.030929 | 0.046120 | 34.609 | Yes |
| rs72755233 | 15 | 100692953 | A/G | -0.067792 | 0.012990 | 0.013854 | 0.025788 | -0.057035 | 0.024164 | 0.005803 | 0.024301 | -0.059410 | 0.048163 | 0.025648 | 0.045942 | 27.236 | No |
| rs78008686 | 16 | 71455088 | T/C | 0.096667 | 0.019265 | -0.143425 | 0.037455 | -0.004307 | 0.035298 | -0.041425 | 0.036634 | 0.059552 | 0.070001 | -0.031815 | 0.065086 | 25.178 | No |
| rs542939 | 17 | 27889986 | C/T | 0.046985 | 0.008690 | -0.024395 | 0.017121 | -0.006971 | 0.015956 | 0.007158 | 0.016189 | 0.016443 | 0.031886 | -0.013275 | 0.029777 | 29.233 | No |
| rs7405472 | 17 | 43222942 | C/G | -0.044347 | 0.009106 | 0.002892 | 0.018116 | 0.025140 | 0.016732 | -0.016353 | 0.017163 | -0.012739 | 0.033878 | 0.014574 | 0.031558 | 23.718 | No |
| rs9905385 | 17 | 59498250 | G/A | -0.063253 | 0.009021 | 0.017280 | 0.017817 | 0.008655 | 0.016324 | 0.043138 | 0.017270 | -0.053529 | 0.032947 | -0.018180 | 0.030325 | 49.165 | Yes |
| rs2854201 | 17 | 61947754 | A/G | 0.053546 | 0.009413 | -0.002523 | 0.018641 | -0.004038 | 0.017185 | -0.001838 | 0.017922 | 0.001833 | 0.034956 | 0.012339 | 0.032495 | 32.359 | Yes |
| rs35699973 | 18 | 20726731 | A/G | 0.059643 | 0.010361 | -0.014914 | 0.020965 | 0.038472 | 0.019123 | -0.009444 | 0.020011 | 0.022141 | 0.039282 | -0.007600 | 0.035769 | 33.137 | Yes |
| rs6054427 | 20 | 6635266 | A/G | -0.047730 | 0.008766 | 0.028634 | 0.017591 | -0.028130 | 0.016171 | 0.007946 | 0.016809 | 0.025596 | 0.033144 | -0.030282 | 0.030409 | 29.647 | No |
| rs143384 | 20 | 34025756 | G/A | 0.068549 | 0.008393 | 0.024968 | 0.016895 | 0.015584 | 0.015716 | 0.014871 | 0.015832 | -0.006150 | 0.031625 | -0.005053 | 0.029601 | 66.706 | Yes |
| rs3827339 | 22 | 33113688 | C/A | -0.052710 | 0.011359 | 0.030721 | 0.022258 | 0.022464 | 0.020529 | 0.015292 | 0.021961 | -0.007058 | 0.041904 | -0.019134 | 0.038481 | 21.533 | No |
| rs112004665 | 22 | 43637078 | T/C | -0.068016 | 0.013478 | 0.052076 | 0.026973 | 0.074933 | 0.024873 | -0.020480 | 0.025522 | 0.046198 | 0.050797 | -0.021942 | 0.047709 | 25.467 | No |

**Table S439:** Height $\rightarrow$ Depressive symptoms (74 SNPs, 30 at the stricter selection threshold)

| | | | | Exposure | | | | | | Outcome | | | | | | | |
|---|---|---|---|---|---|---|---|---|---|---|---|---|---|---|---|---|---|
| SNP | Chr | Position (bp) | EA/OA | $\hat{\gamma}_o$ | SE | $\hat{\gamma}_f$ | SE | $\hat{\gamma}_m$ | SE | $\hat{\beta}_o$ | SE | $\hat{\beta}_f$ | SE | $\hat{\beta}_m$ | SE | $F$ | Strict |
| rs721651 | 1 | 41563329 | C/A | -0.060690 | 0.010260 | 0.021075 | 0.020269 | 0.009006 | 0.018653 | -0.000082 | 0.012928 | 0.002562 | 0.025959 | -0.011190 | 0.023682 | 34.990 | Yes |
| rs945748 | 1 | 103483514 | T/C | -0.043491 | 0.008968 | 0.032649 | 0.017922 | 0.007728 | 0.016822 | 0.019972 | 0.011232 | 0.012782 | 0.022743 | -0.042333 | 0.021213 | 23.518 | No |
| rs61806196 | 1 | 119439951 | T/C | -0.108824 | 0.023418 | 0.122363 | 0.044189 | 0.012165 | 0.042512 | -0.038122 | 0.029099 | 0.047188 | 0.055510 | 0.008044 | 0.053256 | 21.595 | No |
| rs60077625 | 1 | 172098794 | A/G | 0.042251 | 0.009131 | 0.001804 | 0.017959 | -0.006785 | 0.016514 | -0.002216 | 0.011658 | 0.029123 | 0.023031 | -0.020462 | 0.020949 | 21.411 | No |
| rs12048049 | 1 | 218597297 | G/C | 0.048280 | 0.009447 | 0.001287 | 0.018748 | -0.017350 | 0.017264 | -0.000183 | 0.011981 | 0.005099 | 0.023910 | -0.002780 | 0.021902 | 26.118 | No |
| rs6720580 | 2 | 25270433 | C/T | 0.048594 | 0.008610 | -0.012745 | 0.017340 | -0.013117 | 0.015801 | 0.005041 | 0.011002 | 0.011327 | 0.022057 | -0.022509 | 0.019934 | 31.854 | Yes |
| rs3791679 | 2 | 56096892 | G/A | -0.072348 | 0.009832 | 0.016294 | 0.019742 | -0.021444 | 0.018310 | 0.004549 | 0.012246 | 0.014692 | 0.024969 | -0.013951 | 0.023042 | 54.146 | Yes |
| rs114707893 | 2 | 97566051 | T/C | -0.136710 | 0.026858 | 0.077278 | 0.052821 | 0.043739 | 0.049385 | -0.030699 | 0.033298 | -0.001908 | 0.066490 | 0.085652 | 0.061541 | 25.909 | No |
| rs921968 | 2 | 219272294 | T/G | 0.041795 | 0.008377 | -0.035530 | 0.016719 | 0.006683 | 0.015546 | 0.002920 | 0.010441 | 0.000224 | 0.021189 | -0.008959 | 0.019588 | 24.893 | No |
| rs55733211 | 2 | 220177603 | A/G | -0.156139 | 0.029340 | 0.085349 | 0.058089 | 0.045943 | 0.054644 | -0.032616 | 0.036674 | -0.127755 | 0.074155 | 0.195124 | 0.069451 | 28.321 | No |
| rs34855814 | 2 | 239795107 | T/C | -0.039908 | 0.008320 | 0.040431 | 0.016253 | 0.024668 | 0.015312 | -0.006534 | 0.010405 | 0.046673 | 0.020645 | -0.025970 | 0.019336 | 23.008 | No |
| rs2012641 | 3 | 37945154 | T/C | 0.054520 | 0.011421 | -0.023254 | 0.022455 | -0.060421 | 0.020938 | 0.010597 | 0.014364 | -0.010495 | 0.028613 | -0.016717 | 0.026399 | 22.788 | No |
| rs2564923 | 3 | 53103262 | G/A | -0.042782 | 0.008706 | 0.009493 | 0.017220 | 0.007710 | 0.015770 | -0.002795 | 0.011044 | -0.016824 | 0.022006 | 0.021422 | 0.019973 | 24.148 | No |
| rs6764764 | 3 | 134331167 | T/C | -0.041979 | 0.008785 | 0.006804 | 0.017523 | 0.036372 | 0.016148 | -0.006488 | 0.011162 | 0.017147 | 0.022360 | -0.015201 | 0.020422 | 22.834 | No |
| rs1344672 | 3 | 141125705 | G/C | 0.059563 | 0.008262 | 0.014313 | 0.016500 | 0.033567 | 0.015636 | 0.002354 | 0.010286 | 0.029285 | 0.020913 | -0.037628 | 0.019679 | 51.974 | Yes |
| rs764129 | 3 | 185547917 | T/C | 0.045099 | 0.008705 | -0.031237 | 0.017467 | -0.001044 | 0.015884 | 0.010435 | 0.011139 | -0.012636 | 0.022300 | -0.002988 | 0.020097 | 26.841 | No |
| rs13103931 | 4 | 17892400 | G/T | -0.073771 | 0.012267 | -0.018240 | 0.024278 | -0.002452 | 0.022291 | 0.003351 | 0.015441 | 0.025162 | 0.030774 | -0.017448 | 0.028170 | 36.166 | Yes |
| rs17720753 | 4 | 145578667 | C/T | 0.053938 | 0.008346 | -0.001731 | 0.016435 | 0.000215 | 0.015435 | -0.008065 | 0.010370 | 0.045928 | 0.020793 | -0.028248 | 0.019419 | 41.767 | Yes |
| rs35568075 | 4 | 172998242 | G/A | -0.040303 | 0.008647 | 0.017321 | 0.017268 | 0.055976 | 0.015902 | -0.002874 | 0.010992 | -0.017196 | 0.022092 | 0.024649 | 0.020164 | 21.724 | No |
| rs3846512 | 5 | 55022038 | C/T | -0.045433 | 0.008757 | 0.016547 | 0.017284 | 0.009777 | 0.015852 | 0.010431 | 0.011140 | 0.027928 | 0.022076 | -0.042893 | 0.020085 | 26.917 | No |
| rs4916664 | 5 | 88306561 | T/C | -0.043319 | 0.008566 | 0.013542 | 0.016923 | 0.014648 | 0.015502 | -0.003257 | 0.010895 | -0.024486 | 0.021686 | 0.027243 | 0.019671 | 25.574 | No |
| rs74528835 | 5 | 122028219 | G/A | -0.097937 | 0.021368 | 0.043307 | 0.042596 | 0.118188 | 0.041032 | 0.020102 | 0.026534 | -0.009522 | 0.053956 | -0.029216 | 0.051368 | 21.007 | No |
| rs56083751 | 5 | 131664638 | A/T | 0.039877 | 0.008583 | -0.001561 | 0.016903 | -0.003583 | 0.015535 | 0.011797 | 0.010923 | -0.010162 | 0.021600 | -0.003828 | 0.019647 | 21.586 | No |
| rs888678 | 5 | 134409321 | A/G | -0.039791 | 0.008438 | 0.025467 | 0.016690 | 0.008320 | 0.015667 | 0.004933 | 0.010486 | -0.017450 | 0.021117 | 0.005183 | 0.019756 | 22.238 | No |
| rs12198986 | 6 | 7720059 | A/G | 0.050642 | 0.008236 | -0.015788 | 0.016384 | 0.010015 | 0.015301 | -0.009489 | 0.010256 | 0.026187 | 0.020723 | -0.009435 | 0.019306 | 37.808 | Yes |

**Table S439:** Height $\rightarrow$ Depressive symptoms (74 SNPs, 30 at the stricter selection threshold) (continued)

| | | | | Exposure | | | | | | Outcome | | | | | | | |
|---|---|---|---|---|---|---|---|---|---|---|---|---|---|---|---|---|---|
| SNP | Chr | Position (bp) | EA/OA | $\hat{\gamma}_o$ | SE | $\hat{\gamma}_f$ | SE | $\hat{\gamma}_m$ | SE | $\hat{\beta}_o$ | SE | $\hat{\beta}_f$ | SE | $\hat{\beta}_m$ | SE | $F$ | Strict |
| rs41271299 | 6 | 19839415 | T/C | 0.118654 | 0.018661 | 0.001657 | 0.036630 | 0.023292 | 0.034846 | -0.004746 | 0.023195 | -0.050103 | 0.046374 | 0.068740 | 0.043725 | 40.429 | Yes |
| rs7766641 | 6 | 26184102 | A/G | -0.060900 | 0.009435 | -0.030328 | 0.018715 | 0.025731 | 0.017390 | 0.009112 | 0.011750 | 0.003136 | 0.023719 | -0.010376 | 0.022014 | 41.663 | Yes |
| rs2736171 | 6 | 31595487 | G/A | -0.044327 | 0.008623 | 0.034145 | 0.017312 | -0.026108 | 0.016122 | 0.011039 | 0.010821 | -0.035592 | 0.022030 | 0.024297 | 0.020428 | 26.425 | No |
| rs34942621 | 6 | 33646861 | T/C | -0.064512 | 0.012255 | 0.038371 | 0.024579 | 0.055010 | 0.022921 | 0.007949 | 0.015187 | 0.019228 | 0.031144 | -0.018902 | 0.028902 | 27.711 | No |
| rs2797964 | 6 | 34185755 | T/C | -0.092294 | 0.014724 | 0.031515 | 0.029688 | -0.030223 | 0.027123 | 0.007325 | 0.018397 | -0.066691 | 0.037392 | 0.051343 | 0.034000 | 39.291 | Yes |
| rs9401883 | 6 | 126797111 | G/A | 0.040676 | 0.008526 | -0.012483 | 0.017064 | 0.030332 | 0.015634 | -0.021185 | 0.010889 | 0.011302 | 0.021926 | 0.024804 | 0.019940 | 22.761 | No |
| rs6570507 | 6 | 142679572 | A/G | -0.051327 | 0.009060 | -0.051904 | 0.017839 | 0.035117 | 0.016768 | -0.015332 | 0.011279 | 0.002553 | 0.022621 | 0.030730 | 0.021135 | 32.095 | Yes |
| rs798497 | 7 | 2795957 | G/A | -0.050050 | 0.008864 | -0.022422 | 0.017634 | -0.003661 | 0.016585 | -0.028172 | 0.011083 | 0.063435 | 0.022318 | -0.017705 | 0.020836 | 31.882 | Yes |
| rs520161 | 7 | 28210660 | C/T | -0.051040 | 0.009084 | 0.008804 | 0.018014 | -0.009387 | 0.016961 | -0.007081 | 0.011292 | 0.027034 | 0.022850 | -0.012424 | 0.021355 | 31.569 | Yes |
| rs42041 | 7 | 92246744 | G/C | 0.068559 | 0.009616 | -0.010878 | 0.018930 | 0.004470 | 0.017741 | 0.023068 | 0.011947 | 0.025014 | 0.023959 | -0.064875 | 0.022377 | 50.832 | Yes |
| rs12056672 | 8 | 57177012 | A/G | 0.055769 | 0.010036 | -0.027666 | 0.019981 | 0.011443 | 0.018384 | -0.016367 | 0.012709 | -0.015604 | 0.025518 | 0.041478 | 0.023370 | 30.879 | Yes |
| rs17212354 | 8 | 74097990 | C/T | -0.056936 | 0.012416 | 0.048250 | 0.024248 | 0.056857 | 0.022805 | 0.017222 | 0.015593 | -0.048374 | 0.030846 | 0.007726 | 0.028839 | 21.029 | No |
| rs6470764 | 8 | 130725665 | T/C | -0.053513 | 0.010193 | 0.007093 | 0.020210 | 0.000017 | 0.018917 | -0.009938 | 0.012721 | 0.050201 | 0.025602 | -0.028314 | 0.023834 | 27.562 | No |
| rs733254 | 8 | 135638632 | A/C | -0.046067 | 0.009118 | 0.014804 | 0.018248 | 0.024046 | 0.017110 | -0.021408 | 0.011359 | -0.008359 | 0.023085 | 0.040597 | 0.021591 | 25.526 | No |
| rs11144688 | 9 | 78542286 | A/G | -0.064769 | 0.012761 | 0.015153 | 0.024969 | 0.008357 | 0.023520 | 0.005716 | 0.015851 | -0.017623 | 0.031571 | 0.014505 | 0.029738 | 25.761 | No |
| rs2274692 | 9 | 98224360 | G/C | 0.050500 | 0.008903 | 0.012802 | 0.017848 | -0.029045 | 0.016300 | 0.022677 | 0.011307 | -0.020806 | 0.022778 | -0.016887 | 0.020658 | 32.174 | Yes |
| rs7856267 | 9 | 99131139 | C/T | 0.059198 | 0.010707 | -0.025504 | 0.020968 | 0.000653 | 0.019514 | -0.010704 | 0.013512 | -0.060953 | 0.026669 | 0.078587 | 0.024602 | 30.569 | Yes |
| rs12156470 | 9 | 119150166 | G/T | 0.048958 | 0.010494 | -0.072819 | 0.020528 | -0.007287 | 0.019177 | -0.007570 | 0.013309 | -0.029652 | 0.026249 | 0.030441 | 0.024284 | 21.765 | No |
| rs7466269 | 9 | 133464084 | G/A | -0.043940 | 0.008575 | -0.008515 | 0.017133 | 0.030863 | 0.016120 | 0.010012 | 0.010694 | 0.006835 | 0.021745 | -0.031367 | 0.020301 | 26.257 | No |
| rs7092536 | 10 | 81131332 | C/A | -0.043210 | 0.008685 | 0.026210 | 0.017191 | -0.004988 | 0.015697 | 0.010226 | 0.011015 | -0.011561 | 0.021873 | -0.007513 | 0.019800 | 24.753 | No |
| rs10883103 | 10 | 100220280 | G/A | -0.043356 | 0.008957 | 0.053694 | 0.017822 | 0.017831 | 0.016555 | 0.025753 | 0.011379 | -0.065467 | 0.022779 | 0.015914 | 0.020912 | 23.430 | No |
| rs7952436 | 11 | 67024534 | T/C | -0.136669 | 0.014889 | 0.015404 | 0.029136 | 0.036298 | 0.027368 | -0.002376 | 0.018665 | 0.003744 | 0.037047 | -0.000233 | 0.034548 | 84.258 | Yes |
| rs11049681 | 12 | 28661655 | G/A | -0.054792 | 0.008822 | 0.050591 | 0.017538 | -0.024439 | 0.016504 | 0.018364 | 0.010982 | 0.012428 | 0.022122 | -0.035328 | 0.020730 | 38.574 | Yes |
| rs7959830 | 12 | 66347368 | T/G | -0.065009 | 0.008671 | 0.012622 | 0.017417 | -0.001016 | 0.016030 | -0.002509 | 0.011029 | 0.027909 | 0.022193 | -0.017932 | 0.020268 | 56.209 | Yes |
| rs10748128 | 12 | 69827658 | T/G | 0.040045 | 0.008696 | 0.004144 | 0.017185 | -0.010979 | 0.016188 | 0.005705 | 0.010841 | -0.034785 | 0.021762 | 0.021387 | 0.020368 | 21.206 | No |

**Table S439:** Height $\rightarrow$ Depressive symptoms (74 SNPs, 30 at the stricter selection threshold) (continued)

| | | | | Exposure | | | | | | Outcome | | | | | | | |
|---|---|---|---|---|---|---|---|---|---|---|---|---|---|---|---|---|---|
| SNP | Chr | Position (bp) | EA/OA | $\hat{\gamma}_o$ | SE | $\hat{\gamma}_f$ | SE | $\hat{\gamma}_m$ | SE | $\hat{\beta}_o$ | SE | $\hat{\beta}_f$ | SE | $\hat{\beta}_m$ | SE | $F$ | Strict |
| rs2072593 | 12 | 93970026 | C/T | 0.056006 | 0.010114 | 0.004051 | 0.020202 | -0.018777 | 0.018881 | 0.008253 | 0.012632 | 0.068868 | 0.025654 | -0.083202 | 0.023863 | 30.664 | Yes |
| rs12829636 | 12 | 94639322 | G/A | 0.085904 | 0.018137 | -0.078389 | 0.035423 | -0.083420 | 0.033679 | -0.017195 | 0.022745 | -0.034345 | 0.044953 | 0.067197 | 0.042490 | 22.433 | No |
| rs10778161 | 12 | 102367384 | G/A | 0.045063 | 0.009394 | -0.016912 | 0.018761 | -0.019555 | 0.017279 | -0.000529 | 0.011960 | -0.003944 | 0.024029 | 0.002879 | 0.021934 | 23.011 | No |
| rs4942901 | 13 | 50548415 | T/C | 0.055032 | 0.009617 | -0.027043 | 0.019577 | 0.003686 | 0.017854 | 0.006847 | 0.012200 | 0.007307 | 0.025004 | -0.008402 | 0.022678 | 32.745 | Yes |
| rs2295164 | 14 | 92450384 | T/C | -0.047776 | 0.008496 | 0.041482 | 0.016798 | -0.001718 | 0.015497 | 0.012724 | 0.010851 | 0.012784 | 0.021556 | -0.037422 | 0.019651 | 31.622 | Yes |
| rs12592845 | 15 | 48684958 | T/C | -0.067784 | 0.014536 | 0.022943 | 0.028821 | 0.039249 | 0.026937 | 0.027406 | 0.018082 | -0.032518 | 0.036306 | -0.011125 | 0.033718 | 21.745 | No |
| rs35874463 | 15 | 67457698 | G/A | 0.080600 | 0.017213 | 0.001369 | 0.035040 | 0.012272 | 0.033075 | -0.011611 | 0.021411 | 0.003026 | 0.043978 | 0.026846 | 0.041383 | 21.926 | No |
| rs5742915 | 15 | 74336633 | C/T | 0.039501 | 0.008262 | -0.007920 | 0.016312 | -0.002092 | 0.015112 | 0.012889 | 0.010339 | -0.025723 | 0.020669 | -0.000702 | 0.019070 | 22.858 | No |
| rs4842838 | 15 | 84582124 | T/G | 0.056720 | 0.008263 | 0.015479 | 0.016357 | -0.026576 | 0.015346 | -0.010573 | 0.010304 | 0.044609 | 0.020707 | -0.016522 | 0.019354 | 47.119 | Yes |
| rs1516796 | 15 | 89353798 | A/C | 0.039288 | 0.008578 | -0.001272 | 0.016858 | -0.009328 | 0.015517 | -0.007357 | 0.010895 | 0.019417 | 0.021547 | -0.006664 | 0.019684 | 20.977 | No |
| rs28407189 | 15 | 89400680 | G/A | -0.138346 | 0.023735 | 0.047370 | 0.048157 | -0.080222 | 0.045666 | -0.052444 | 0.029655 | 0.155280 | 0.061218 | -0.051376 | 0.057332 | 33.975 | Yes |
| rs12148547 | 15 | 89446301 | A/G | -0.047538 | 0.009420 | 0.054422 | 0.018609 | -0.003463 | 0.017088 | 0.003054 | 0.011926 | -0.002970 | 0.023810 | -0.001471 | 0.021708 | 25.467 | No |
| rs2871865 | 15 | 99194896 | G/C | -0.075896 | 0.012901 | 0.012448 | 0.025747 | 0.012762 | 0.023822 | 0.016898 | 0.016065 | -0.004311 | 0.032582 | -0.027478 | 0.030112 | 34.609 | Yes |
| rs72755233 | 15 | 100692953 | A/G | -0.067792 | 0.012990 | 0.013854 | 0.025788 | -0.057035 | 0.024164 | -0.000477 | 0.016156 | 0.023869 | 0.032628 | -0.005859 | 0.030560 | 27.236 | No |
| rs78008686 | 16 | 71455088 | T/C | 0.096667 | 0.019265 | -0.143425 | 0.037455 | -0.004307 | 0.035298 | -0.002562 | 0.024165 | -0.046202 | 0.047775 | 0.061591 | 0.044839 | 25.178 | No |
| rs542939 | 17 | 27889986 | C/T | 0.046985 | 0.008690 | -0.024395 | 0.017121 | -0.006971 | 0.015956 | 0.019275 | 0.010830 | -0.001636 | 0.021704 | -0.031937 | 0.020094 | 29.233 | No |
| rs7405472 | 17 | 43222942 | C/G | -0.044347 | 0.009106 | 0.002892 | 0.018116 | 0.025140 | 0.016732 | -0.008312 | 0.011569 | 0.014826 | 0.023087 | 0.007814 | 0.021132 | 23.718 | No |
| rs9905385 | 17 | 59498250 | G/A | -0.063253 | 0.009021 | 0.017280 | 0.017817 | 0.008655 | 0.016324 | -0.001418 | 0.011461 | -0.027791 | 0.022831 | 0.020419 | 0.020711 | 49.165 | Yes |
| rs2854201 | 17 | 61947754 | A/G | 0.053546 | 0.009413 | -0.002523 | 0.018641 | -0.004038 | 0.017185 | -0.010987 | 0.011922 | -0.001943 | 0.023835 | 0.019507 | 0.021730 | 32.359 | Yes |
| rs35699973 | 18 | 20726731 | A/G | 0.059643 | 0.010361 | -0.014914 | 0.020965 | 0.038472 | 0.019123 | 0.009778 | 0.013032 | -0.020646 | 0.026602 | 0.005924 | 0.024142 | 33.137 | Yes |
| rs6054427 | 20 | 6635266 | A/G | -0.047730 | 0.008766 | 0.028634 | 0.017591 | -0.028130 | 0.016171 | -0.020906 | 0.011169 | 0.034076 | 0.022510 | 0.016596 | 0.020515 | 29.647 | No |
| rs143384 | 20 | 34025756 | G/A | 0.068549 | 0.008393 | 0.024968 | 0.016895 | 0.015584 | 0.015716 | 0.018557 | 0.010471 | 0.014271 | 0.021415 | -0.044850 | 0.019866 | 66.706 | Yes |
| rs3827339 | 22 | 33113688 | C/A | -0.052710 | 0.011359 | 0.030721 | 0.022258 | 0.022464 | 0.020529 | -0.012074 | 0.014339 | 0.015253 | 0.028398 | 0.009420 | 0.025990 | 21.533 | No |
| rs112004665 | 22 | 43637078 | T/C | -0.068016 | 0.013478 | 0.052076 | 0.026973 | 0.074933 | 0.024873 | -0.013821 | 0.016993 | -0.063645 | 0.034205 | 0.096945 | 0.031393 | 25.467 | No |

**Table S440:** Height → Diastolic blood pressure (74 SNPs, 30 at the stricter selection threshold)

| | | | | Exposure | | | | | | Outcome | | | | | | | |
|---|---|---|---|---|---|---|---|---|---|---|---|---|---|---|---|---|---|
| SNP | Chr | Position (bp) | EA/OA | $\hat{\gamma}_o$ | SE | $\hat{\gamma}_f$ | SE | $\hat{\gamma}_m$ | SE | $\hat{\beta}_o$ | SE | $\hat{\beta}_f$ | SE | $\hat{\beta}_m$ | SE | $F$ | Strict |
| rs721651 | 1 | 41563329 | C/A | -0.060690 | 0.010260 | 0.021075 | 0.020269 | 0.009006 | 0.018653 | 0.011980 | 0.012425 | -0.012377 | 0.025157 | 0.013319 | 0.023064 | 34.990 | Yes |
| rs945748 | 1 | 103483514 | T/C | -0.043491 | 0.008968 | 0.032649 | 0.017922 | 0.007728 | 0.016822 | -0.019306 | 0.010821 | 0.031788 | 0.022103 | 0.012894 | 0.020665 | 23.518 | No |
| rs61806196 | 1 | 119439951 | T/C | -0.108824 | 0.023418 | 0.122363 | 0.044189 | 0.012165 | 0.042512 | 0.046124 | 0.028196 | -0.105292 | 0.054324 | -0.013375 | 0.052054 | 21.595 | No |
| rs60077625 | 1 | 172098794 | A/G | 0.042251 | 0.009131 | 0.001804 | 0.017959 | -0.006785 | 0.016514 | -0.013363 | 0.011158 | 0.025132 | 0.022399 | 0.011415 | 0.020407 | 21.411 | No |
| rs12048049 | 1 | 218597297 | G/C | 0.048280 | 0.009447 | 0.001287 | 0.018748 | -0.017350 | 0.017264 | 0.001219 | 0.011502 | -0.005919 | 0.023307 | -0.009041 | 0.021362 | 26.118 | No |
| rs6720580 | 2 | 25270433 | C/T | 0.048594 | 0.008610 | -0.012745 | 0.017340 | -0.013117 | 0.015801 | -0.000779 | 0.010537 | -0.014654 | 0.021464 | 0.032435 | 0.019465 | 31.854 | Yes |
| rs3791679 | 2 | 56096892 | G/A | -0.072348 | 0.009832 | 0.016294 | 0.019742 | -0.021444 | 0.018310 | -0.010575 | 0.011818 | 0.010171 | 0.024368 | 0.005926 | 0.022536 | 54.146 | Yes |
| rs114707893 | 2 | 97566051 | T/C | -0.136710 | 0.026858 | 0.077278 | 0.052821 | 0.043739 | 0.049385 | 0.054568 | 0.032187 | 0.031068 | 0.065040 | -0.104944 | 0.060453 | 25.909 | No |
| rs921968 | 2 | 219272294 | T/G | 0.041795 | 0.008377 | -0.035530 | 0.016719 | 0.006683 | 0.015546 | -0.006680 | 0.010076 | 0.040773 | 0.020643 | -0.023654 | 0.019139 | 24.893 | No |
| rs55733211 | 2 | 220177603 | A/G | -0.156139 | 0.029340 | 0.085349 | 0.058089 | 0.045943 | 0.054644 | 0.068176 | 0.035507 | -0.074100 | 0.072130 | -0.027296 | 0.067599 | 28.321 | No |
| rs34855814 | 2 | 239795107 | T/C | -0.039908 | 0.008320 | 0.040431 | 0.016253 | 0.024668 | 0.015312 | 0.004622 | 0.010030 | 0.000672 | 0.020127 | -0.012484 | 0.018867 | 23.008 | No |
| rs2012641 | 3 | 37945154 | T/C | 0.054520 | 0.011421 | -0.023254 | 0.022455 | -0.060421 | 0.020938 | 0.011577 | 0.013834 | -0.033476 | 0.027887 | 0.004642 | 0.025817 | 22.788 | No |
| rs2564923 | 3 | 53103262 | G/A | -0.042782 | 0.008706 | 0.009493 | 0.017220 | 0.007710 | 0.015770 | 0.001132 | 0.010604 | 0.015295 | 0.021390 | 0.004704 | 0.019474 | 24.148 | No |
| rs6764764 | 3 | 134331167 | T/C | -0.041979 | 0.008785 | 0.006804 | 0.017523 | 0.036372 | 0.016148 | 0.009692 | 0.010712 | -0.021128 | 0.021785 | 0.023685 | 0.019951 | 22.834 | No |
| rs1344672 | 3 | 141125705 | G/C | 0.059563 | 0.008262 | 0.014313 | 0.016500 | 0.033567 | 0.015636 | 0.010906 | 0.009932 | -0.018911 | 0.020364 | 0.016696 | 0.019209 | 51.974 | Yes |
| rs764129 | 3 | 185547917 | T/C | 0.045099 | 0.008705 | -0.031237 | 0.017467 | -0.001044 | 0.015884 | 0.001217 | 0.010667 | -0.013899 | 0.021718 | 0.007676 | 0.019632 | 26.841 | No |
| rs13103931 | 4 | 17892400 | G/T | -0.073771 | 0.012267 | -0.018240 | 0.024278 | -0.002452 | 0.022291 | 0.045021 | 0.014894 | 0.007323 | 0.030056 | -0.053436 | 0.027557 | 36.166 | Yes |
| rs17720753 | 4 | 145578667 | C/T | 0.053938 | 0.008346 | -0.001731 | 0.016435 | 0.000215 | 0.015435 | 0.002166 | 0.010017 | 0.003604 | 0.020328 | -0.008816 | 0.019016 | 41.767 | Yes |
| rs35568075 | 4 | 172998242 | G/A | -0.040303 | 0.008647 | 0.017321 | 0.017268 | 0.055976 | 0.015902 | 0.005917 | 0.010557 | -0.020920 | 0.021469 | 0.007641 | 0.019651 | 21.724 | No |
| rs3846512 | 5 | 55022038 | C/T | -0.045433 | 0.008757 | 0.016547 | 0.017284 | 0.009777 | 0.015852 | 0.012437 | 0.010691 | -0.024622 | 0.021494 | 0.012160 | 0.019610 | 26.917 | No |
| rs4916664 | 5 | 88306561 | T/C | -0.043319 | 0.008566 | 0.013542 | 0.016923 | 0.014648 | 0.015502 | -0.011379 | 0.010453 | 0.020896 | 0.021046 | 0.003603 | 0.019152 | 25.574 | No |
| rs74528835 | 5 | 122028219 | G/A | -0.097937 | 0.021368 | 0.043307 | 0.042596 | 0.118188 | 0.041032 | 0.051070 | 0.025615 | -0.087744 | 0.052938 | -0.011026 | 0.050485 | 21.007 | No |
| rs56083751 | 5 | 131664638 | A/T | 0.039877 | 0.008583 | -0.001561 | 0.016903 | -0.003583 | 0.015535 | -0.000675 | 0.010479 | -0.034723 | 0.021050 | 0.004167 | 0.019156 | 21.586 | No |
| rs888678 | 5 | 134409321 | A/G | -0.039791 | 0.008438 | 0.025467 | 0.016690 | 0.008320 | 0.015667 | 0.006041 | 0.010130 | 0.013939 | 0.020619 | -0.014951 | 0.019280 | 22.238 | No |
| rs12198986 | 6 | 7720059 | A/G | 0.050642 | 0.008236 | -0.015788 | 0.016384 | 0.010015 | 0.015301 | 0.006791 | 0.009899 | 0.025128 | 0.020210 | -0.042833 | 0.018823 | 37.808 | Yes |

**Table S440:** Height → Diastolic blood pressure (74 SNPs, 30 at the stricter selection threshold) (continued)

| | | | | Exposure | | | | | | Outcome | | | | | | | |
|---|---|---|---|---|---|---|---|---|---|---|---|---|---|---|---|---|---|
| SNP | Chr | Position (bp) | EA/OA | $\hat{\gamma}_o$ | SE | $\hat{\gamma}_f$ | SE | $\hat{\gamma}_m$ | SE | $\hat{\beta}_o$ | SE | $\hat{\beta}_f$ | SE | $\hat{\beta}_m$ | SE | $F$ | Strict |
| rs41271299 | 6 | 19839415 | T/C | 0.118654 | 0.018661 | 0.001657 | 0.036630 | 0.023292 | 0.034846 | 0.013895 | 0.022421 | -0.012426 | 0.045244 | -0.006748 | 0.042722 | 40.429 | Yes |
| rs7766641 | 6 | 26184102 | A/G | -0.060900 | 0.009435 | -0.030328 | 0.018715 | 0.025731 | 0.017390 | 0.014975 | 0.011352 | -0.017162 | 0.023068 | -0.032620 | 0.021425 | 41.663 | Yes |
| rs2736171 | 6 | 31595487 | G/A | -0.044327 | 0.008623 | 0.034145 | 0.017312 | -0.026108 | 0.016122 | 0.020934 | 0.010413 | -0.014771 | 0.021488 | 0.007431 | 0.019928 | 26.425 | No |
| rs34942621 | 6 | 33646861 | T/C | -0.064512 | 0.012255 | 0.038371 | 0.024579 | 0.055010 | 0.022921 | 0.005580 | 0.014715 | 0.002734 | 0.030488 | 0.006484 | 0.028274 | 27.711 | No |
| rs2797964 | 6 | 34185755 | T/C | -0.092294 | 0.014724 | 0.031515 | 0.029688 | -0.030223 | 0.027123 | 0.019942 | 0.017765 | 0.008759 | 0.036477 | -0.077396 | 0.033280 | 39.291 | Yes |
| rs9401883 | 6 | 126797111 | G/A | 0.040676 | 0.008526 | -0.012483 | 0.017064 | 0.030332 | 0.015634 | -0.003496 | 0.010423 | 0.045379 | 0.021274 | -0.019646 | 0.019399 | 22.761 | No |
| rs6570507 | 6 | 142679572 | A/G | -0.051327 | 0.009060 | -0.051904 | 0.017839 | 0.035117 | 0.016768 | 0.004405 | 0.010904 | -0.001470 | 0.022093 | -0.015826 | 0.020682 | 32.095 | Yes |
| rs798497 | 7 | 2795957 | G/A | -0.050050 | 0.008864 | -0.022422 | 0.017634 | -0.003661 | 0.016585 | -0.009032 | 0.010698 | 0.018320 | 0.021790 | 0.011899 | 0.020409 | 31.882 | Yes |
| rs520161 | 7 | 28210660 | C/T | -0.051040 | 0.009084 | 0.008804 | 0.018014 | -0.009387 | 0.016961 | 0.010615 | 0.010889 | -0.041934 | 0.022264 | 0.019732 | 0.020848 | 31.569 | Yes |
| rs42041 | 7 | 92246744 | G/C | 0.068559 | 0.009616 | -0.010878 | 0.018930 | 0.004470 | 0.017741 | 0.004507 | 0.011549 | 0.007251 | 0.023348 | -0.006251 | 0.021803 | 50.832 | Yes |
| rs12056672 | 8 | 57177012 | A/G | 0.055769 | 0.010036 | -0.027666 | 0.019981 | 0.011443 | 0.018384 | -0.026818 | 0.012192 | -0.000032 | 0.024782 | 0.042947 | 0.022703 | 30.879 | Yes |
| rs17212354 | 8 | 74097990 | C/T | -0.056936 | 0.012416 | 0.048250 | 0.024248 | 0.056857 | 0.022805 | -0.007570 | 0.015011 | 0.040752 | 0.030109 | -0.027137 | 0.028175 | 21.029 | No |
| rs6470764 | 8 | 130725665 | T/C | -0.053513 | 0.010193 | 0.007093 | 0.020210 | 0.000017 | 0.018917 | -0.000114 | 0.012258 | 0.019200 | 0.024953 | -0.010768 | 0.023316 | 27.562 | No |
| rs733254 | 8 | 135638632 | A/C | -0.046067 | 0.009118 | 0.014804 | 0.018248 | 0.024046 | 0.017110 | 0.006118 | 0.010960 | 0.035296 | 0.022487 | -0.026818 | 0.021037 | 25.526 | No |
| rs11144688 | 9 | 78542286 | A/G | -0.064769 | 0.012761 | 0.015153 | 0.024969 | 0.008357 | 0.023520 | -0.008840 | 0.015288 | 0.039660 | 0.030777 | -0.008941 | 0.028895 | 25.761 | No |
| rs2274692 | 9 | 98224360 | G/C | 0.050500 | 0.008903 | 0.012802 | 0.017848 | -0.029045 | 0.016300 | 0.006986 | 0.010875 | -0.007700 | 0.022151 | -0.014527 | 0.020137 | 32.174 | Yes |
| rs7856267 | 9 | 99131139 | C/T | 0.059198 | 0.010707 | -0.025504 | 0.020968 | 0.000653 | 0.019514 | -0.034118 | 0.012976 | 0.048134 | 0.026084 | 0.014785 | 0.024083 | 30.569 | Yes |
| rs12156470 | 9 | 119150166 | G/T | 0.048958 | 0.010494 | -0.072819 | 0.020528 | -0.007287 | 0.019177 | 0.008584 | 0.012783 | -0.009364 | 0.025568 | -0.007584 | 0.023684 | 21.765 | No |
| rs7466269 | 9 | 133464084 | G/A | -0.043940 | 0.008575 | -0.008515 | 0.017133 | 0.030863 | 0.016120 | 0.018696 | 0.010318 | -0.038603 | 0.021186 | 0.014531 | 0.019837 | 26.257 | No |
| rs7092536 | 10 | 81131332 | C/A | -0.043210 | 0.008685 | 0.026210 | 0.017191 | -0.004988 | 0.015697 | -0.004933 | 0.010563 | 0.010333 | 0.021293 | 0.007606 | 0.019343 | 24.753 | No |
| rs10883103 | 10 | 100220280 | G/A | -0.043356 | 0.008957 | 0.053694 | 0.017822 | 0.017831 | 0.016555 | 0.014255 | 0.010919 | -0.028301 | 0.022138 | 0.000365 | 0.020409 | 23.430 | No |
| rs7952436 | 11 | 67024534 | T/C | -0.136669 | 0.014889 | 0.015404 | 0.029136 | 0.036298 | 0.027368 | -0.018428 | 0.017917 | 0.038313 | 0.036076 | 0.009436 | 0.033729 | 84.258 | Yes |
| rs11049681 | 12 | 28661655 | G/A | -0.054792 | 0.008822 | 0.050591 | 0.017538 | -0.024439 | 0.016504 | 0.006498 | 0.010595 | -0.001377 | 0.021660 | -0.010597 | 0.020303 | 38.574 | Yes |
| rs7959830 | 12 | 66347368 | T/G | -0.065009 | 0.008671 | 0.012622 | 0.017417 | -0.001016 | 0.016030 | 0.001774 | 0.010585 | 0.007812 | 0.021630 | -0.007427 | 0.019776 | 56.209 | Yes |
| rs10748128 | 12 | 69827658 | T/G | 0.040045 | 0.008696 | 0.004144 | 0.017185 | -0.010979 | 0.016188 | 0.019698 | 0.010457 | -0.029409 | 0.021235 | -0.008683 | 0.019932 | 21.206 | No |

**Table S440:** Height $\rightarrow$ Diastolic blood pressure (74 SNPs, 30 at the stricter selection threshold) (continued)

| | | | | Exposure | | | | | | Outcome | | | | | | | |
| --- | --- | --- | --- | --- | --- | --- | --- | --- | --- | --- | --- | --- | --- | --- | --- | --- | --- |
| SNP | Chr | Position (bp) | EA/OA | $\hat{\gamma}_o$ | SE | $\hat{\gamma}_f$ | SE | $\hat{\gamma}_m$ | SE | $\hat{\beta}_o$ | SE | $\hat{\beta}_f$ | SE | $\hat{\beta}_m$ | SE | $F$ | Strict |
| rs2072593 | 12 | 93970026 | C/T | 0.056006 | 0.010114 | 0.004051 | 0.020202 | -0.018777 | 0.018881 | 0.012353 | 0.012167 | 0.029767 | 0.024932 | -0.058595 | 0.023223 | 30.664 | Yes |
| rs12829636 | 12 | 94639322 | G/A | 0.085904 | 0.018137 | -0.078389 | 0.035423 | -0.083420 | 0.033679 | -0.030126 | 0.021891 | 0.057156 | 0.043685 | -0.007221 | 0.041234 | 22.433 | No |
| rs10778161 | 12 | 102367384 | G/A | 0.045063 | 0.009394 | -0.016912 | 0.018761 | -0.019555 | 0.017279 | -0.007741 | 0.011457 | -0.040258 | 0.023437 | 0.046489 | 0.021444 | 23.011 | No |
| rs4942901 | 13 | 50548415 | T/C | 0.055032 | 0.009617 | -0.027043 | 0.019577 | 0.003686 | 0.017854 | 0.009027 | 0.011728 | -0.025379 | 0.024351 | 0.000067 | 0.022128 | 32.745 | Yes |
| rs2295164 | 14 | 92450384 | T/C | -0.047776 | 0.008496 | 0.041482 | 0.016798 | -0.001718 | 0.015497 | 0.018052 | 0.010402 | -0.012116 | 0.020967 | -0.013754 | 0.019172 | 31.622 | Yes |
| rs12592845 | 15 | 48684958 | T/C | -0.067784 | 0.014536 | 0.022943 | 0.028821 | 0.039249 | 0.026937 | -0.023356 | 0.017467 | 0.033130 | 0.035484 | 0.020651 | 0.032990 | 21.745 | No |
| rs35874463 | 15 | 67457698 | G/A | 0.080600 | 0.017213 | 0.001369 | 0.035040 | 0.012272 | 0.033075 | -0.011995 | 0.020674 | 0.014174 | 0.043007 | 0.021825 | 0.040424 | 21.926 | No |
| rs5742915 | 15 | 74336633 | C/T | 0.039501 | 0.008262 | -0.007920 | 0.016312 | -0.002092 | 0.015112 | -0.008124 | 0.009961 | -0.002648 | 0.020139 | 0.003029 | 0.018613 | 22.858 | No |
| rs4842838 | 15 | 84582124 | T/G | 0.056720 | 0.008263 | 0.015479 | 0.016357 | -0.026576 | 0.015346 | -0.002826 | 0.009941 | 0.008419 | 0.020242 | -0.000634 | 0.018937 | 47.119 | Yes |
| rs1516796 | 15 | 89353798 | A/C | 0.039288 | 0.008578 | -0.001272 | 0.016858 | -0.009328 | 0.015517 | 0.007180 | 0.010470 | 0.023503 | 0.020983 | -0.040911 | 0.019190 | 20.977 | No |
| rs28407189 | 15 | 89400680 | G/A | -0.138346 | 0.023735 | 0.047370 | 0.048157 | -0.080222 | 0.045666 | 0.055193 | 0.028692 | -0.086616 | 0.059645 | -0.049158 | 0.056093 | 33.975 | Yes |
| rs12148547 | 15 | 89446301 | A/G | -0.047538 | 0.009420 | 0.054422 | 0.018609 | -0.003463 | 0.017088 | -0.001742 | 0.011450 | 0.012398 | 0.023175 | -0.016978 | 0.021184 | 25.467 | No |
| rs2871865 | 15 | 99194896 | G/C | -0.075896 | 0.012901 | 0.012448 | 0.025747 | 0.012762 | 0.023822 | 0.011590 | 0.015524 | -0.012975 | 0.031590 | 0.012575 | 0.029181 | 34.609 | Yes |
| rs72755233 | 15 | 100692953 | A/G | -0.067792 | 0.012990 | 0.013854 | 0.025788 | -0.057035 | 0.024164 | 0.000705 | 0.015624 | -0.014521 | 0.031913 | 0.021042 | 0.029823 | 27.236 | No |
| rs78008686 | 16 | 71455088 | T/C | 0.096667 | 0.019265 | -0.143425 | 0.037455 | -0.004307 | 0.035298 | -0.017315 | 0.023190 | 0.002553 | 0.046325 | -0.007315 | 0.043494 | 25.178 | No |
| rs542939 | 17 | 27889986 | C/T | 0.046985 | 0.008690 | -0.024395 | 0.017121 | -0.006971 | 0.015956 | 0.010980 | 0.010447 | -0.024442 | 0.021206 | -0.001634 | 0.019668 | 29.233 | No |
| rs7405472 | 17 | 43222942 | C/G | -0.044347 | 0.009106 | 0.002892 | 0.018116 | 0.025140 | 0.016732 | 0.010090 | 0.011102 | 0.025264 | 0.022495 | -0.015738 | 0.020646 | 23.718 | No |
| rs9905385 | 17 | 59498250 | G/A | -0.063253 | 0.009021 | 0.017280 | 0.017817 | 0.008655 | 0.016324 | 0.003544 | 0.011009 | 0.013656 | 0.022159 | 0.001512 | 0.020166 | 49.165 | Yes |
| rs2854201 | 17 | 61947754 | A/G | 0.053546 | 0.009413 | -0.002523 | 0.018641 | -0.004038 | 0.017185 | -0.002334 | 0.011436 | 0.000350 | 0.023069 | -0.005132 | 0.021100 | 32.359 | Yes |
| rs35699973 | 18 | 20726731 | A/G | 0.059643 | 0.010361 | -0.014914 | 0.020965 | 0.038472 | 0.019123 | 0.030534 | 0.012548 | -0.013953 | 0.025873 | -0.031192 | 0.023551 | 33.137 | Yes |
| rs6054427 | 20 | 6635266 | A/G | -0.047730 | 0.008766 | 0.028634 | 0.017591 | -0.028130 | 0.016171 | 0.003823 | 0.010704 | -0.002492 | 0.021881 | -0.006701 | 0.019970 | 29.647 | No |
| rs143384 | 20 | 34025756 | G/A | 0.068549 | 0.008393 | 0.024968 | 0.016895 | 0.015584 | 0.015716 | -0.000151 | 0.010091 | -0.002660 | 0.020881 | 0.004865 | 0.019415 | 66.706 | Yes |
| rs3827339 | 22 | 33113688 | C/A | -0.052710 | 0.011359 | 0.030721 | 0.022258 | 0.022464 | 0.020529 | 0.029648 | 0.013807 | -0.022606 | 0.027623 | -0.037610 | 0.025352 | 21.533 | No |
| rs112004665 | 22 | 43637078 | T/C | -0.068016 | 0.013478 | 0.052076 | 0.026973 | 0.074933 | 0.024873 | 0.004542 | 0.016362 | -0.002305 | 0.033329 | -0.010651 | 0.030669 | 25.467 | No |

**Table S441:** Height $\rightarrow$ Drinks per week (74 SNPs, 30 at the stricter selection threshold)

| | | | | Exposure | | | | | | Outcome | | | | | | | |
|---|---|---|---|---|---|---|---|---|---|---|---|---|---|---|---|---|---|
| SNP | Chr | Position (bp) | EA/OA | $\hat{\gamma}_o$ | SE | $\hat{\gamma}_f$ | SE | $\hat{\gamma}_m$ | SE | $\hat{\beta}_o$ | SE | $\hat{\beta}_f$ | SE | $\hat{\beta}_m$ | SE | $F$ | Strict |
| rs721651 | 1 | 41563329 | C/A | -0.060690 | 0.010260 | 0.021075 | 0.020269 | 0.009006 | 0.018653 | -0.045391 | 0.021889 | 0.034396 | 0.045506 | 0.028740 | 0.041237 | 34.990 | Yes |
| rs945748 | 1 | 103483514 | T/C | -0.043491 | 0.008968 | 0.032649 | 0.017922 | 0.007728 | 0.016822 | 0.020589 | 0.019031 | -0.032100 | 0.038630 | -0.026265 | 0.036257 | 23.518 | No |
| rs61806196 | 1 | 119439951 | T/C | -0.108824 | 0.023418 | 0.122363 | 0.044189 | 0.012165 | 0.042512 | -0.035528 | 0.048140 | 0.046963 | 0.090937 | 0.042203 | 0.086433 | 21.595 | No |
| rs60077625 | 1 | 172098794 | A/G | 0.042251 | 0.009131 | 0.001804 | 0.017959 | -0.006785 | 0.016514 | 0.006280 | 0.020048 | 0.023129 | 0.039195 | -0.035762 | 0.035852 | 21.411 | No |
| rs12048049 | 1 | 218597297 | G/C | 0.048280 | 0.009447 | 0.001287 | 0.018748 | -0.017350 | 0.017264 | -0.031578 | 0.020336 | -0.013402 | 0.040646 | 0.062312 | 0.037083 | 26.118 | No |
| rs6720580 | 2 | 25270433 | C/T | 0.048594 | 0.008610 | -0.012745 | 0.017340 | -0.013117 | 0.015801 | -0.025793 | 0.018728 | 0.065290 | 0.037228 | -0.017118 | 0.033875 | 31.854 | Yes |
| rs3791679 | 2 | 56096892 | G/A | -0.072348 | 0.009832 | 0.016294 | 0.019742 | -0.021444 | 0.018310 | 0.009800 | 0.020748 | 0.001685 | 0.041999 | -0.027360 | 0.039253 | 54.146 | Yes |
| rs114707893 | 2 | 97566051 | T/C | -0.136710 | 0.026858 | 0.077278 | 0.052821 | 0.043739 | 0.049385 | 0.029014 | 0.057628 | -0.010720 | 0.107813 | -0.095037 | 0.101302 | 25.909 | No |
| rs921968 | 2 | 219272294 | T/G | 0.041795 | 0.008377 | -0.035530 | 0.016719 | 0.006683 | 0.015546 | -0.019165 | 0.017745 | 0.076787 | 0.036209 | -0.036667 | 0.033093 | 24.893 | No |
| rs55733211 | 2 | 220177603 | A/G | -0.156139 | 0.029340 | 0.085349 | 0.058089 | 0.045943 | 0.054644 | -0.044727 | 0.063994 | 0.154918 | 0.128681 | -0.055699 | 0.122748 | 28.321 | No |
| rs34855814 | 2 | 239795107 | T/C | -0.039908 | 0.008320 | 0.040431 | 0.016253 | 0.024668 | 0.015312 | -0.012904 | 0.017760 | 0.029187 | 0.035323 | -0.012867 | 0.033084 | 23.008 | No |
| rs2012641 | 3 | 37945154 | T/C | 0.054520 | 0.011421 | -0.023254 | 0.022455 | -0.060421 | 0.020938 | -0.011941 | 0.024300 | 0.000918 | 0.047333 | 0.019636 | 0.044030 | 22.788 | No |
| rs2564923 | 3 | 53103262 | G/A | -0.042782 | 0.008706 | 0.009493 | 0.017220 | 0.007710 | 0.015770 | -0.008894 | 0.018777 | -0.022039 | 0.037065 | 0.037388 | 0.033863 | 24.148 | No |
| rs6764764 | 3 | 134331167 | T/C | -0.041979 | 0.008785 | 0.006804 | 0.017523 | 0.036372 | 0.016148 | 0.015040 | 0.018866 | 0.000393 | 0.037541 | -0.028070 | 0.034637 | 22.834 | No |
| rs1344672 | 3 | 141125705 | G/C | 0.059563 | 0.008262 | 0.014313 | 0.016500 | 0.033567 | 0.015636 | 0.008182 | 0.017359 | 0.002455 | 0.035221 | -0.005644 | 0.033325 | 51.974 | Yes |
| rs764129 | 3 | 185547917 | T/C | 0.045099 | 0.008705 | -0.031237 | 0.017467 | -0.001044 | 0.015884 | 0.011996 | 0.018928 | -0.080041 | 0.037759 | 0.042259 | 0.034344 | 26.841 | No |
| rs13103931 | 4 | 17892400 | G/T | -0.073771 | 0.012267 | -0.018240 | 0.024278 | -0.002452 | 0.022291 | 0.023635 | 0.026407 | 0.009536 | 0.052180 | -0.091077 | 0.047215 | 36.166 | Yes |
| rs17720753 | 4 | 145578667 | C/T | 0.053938 | 0.008346 | -0.001731 | 0.016435 | 0.000215 | 0.015435 | -0.020461 | 0.017505 | 0.069165 | 0.035555 | -0.024653 | 0.033405 | 41.767 | Yes |
| rs35568075 | 4 | 172998242 | G/A | -0.040303 | 0.008647 | 0.017321 | 0.017268 | 0.055976 | 0.015902 | 0.010579 | 0.018541 | 0.030079 | 0.037568 | -0.055202 | 0.034597 | 21.724 | No |
| rs3846512 | 5 | 55022038 | C/T | -0.045433 | 0.008757 | 0.016547 | 0.017284 | 0.009777 | 0.015852 | 0.023995 | 0.018808 | 0.031262 | 0.036977 | -0.074195 | 0.034196 | 26.917 | No |
| rs4916664 | 5 | 88306561 | T/C | -0.043319 | 0.008566 | 0.013542 | 0.016923 | 0.014648 | 0.015502 | -0.031172 | 0.018406 | 0.042372 | 0.037268 | 0.021427 | 0.033907 | 25.574 | No |
| rs74528835 | 5 | 122028219 | G/A | -0.097937 | 0.021368 | 0.043307 | 0.042596 | 0.118188 | 0.041032 | -0.050167 | 0.045012 | -0.009078 | 0.090355 | 0.103117 | 0.088049 | 21.007 | No |
| rs56083751 | 5 | 131664638 | A/T | 0.039877 | 0.008583 | -0.001561 | 0.016903 | -0.003583 | 0.015535 | -0.003810 | 0.018564 | 0.004630 | 0.036448 | -0.003006 | 0.032959 | 21.586 | No |
| rs888678 | 5 | 134409321 | A/G | -0.039791 | 0.008438 | 0.025467 | 0.016690 | 0.008320 | 0.015667 | 0.019783 | 0.017844 | -0.015270 | 0.035871 | -0.016577 | 0.033887 | 22.238 | No |
| rs12198986 | 6 | 7720059 | A/G | 0.050642 | 0.008236 | -0.015788 | 0.016384 | 0.010015 | 0.015301 | 0.018497 | 0.017420 | -0.041924 | 0.034924 | 0.002605 | 0.032440 | 37.808 | Yes |

**Table S441:** Height $\rightarrow$ Drinks per week (74 SNPs, 30 at the stricter selection threshold) (continued)

| | | | | Exposure | | | | | | Outcome | | | | | | | |
|---|---|---|---|---|---|---|---|---|---|---|---|---|---|---|---|---|---|
| SNP | Chr | Position (bp) | EA/OA | $\hat{\gamma}_o$ | SE | $\hat{\gamma}_f$ | SE | $\hat{\gamma}_m$ | SE | $\hat{\beta}_o$ | SE | $\hat{\beta}_f$ | SE | $\hat{\beta}_m$ | SE | $F$ | Strict |
| rs41271299 | 6 | 19839415 | T/C | 0.118654 | 0.018661 | 0.001657 | 0.036630 | 0.023292 | 0.034846 | -0.017988 | 0.039440 | 0.037684 | 0.077005 | 0.000594 | 0.072354 | 40.429 | Yes |
| rs7766641 | 6 | 26184102 | A/G | -0.060900 | 0.009435 | -0.030328 | 0.018715 | 0.025731 | 0.017390 | -0.017619 | 0.019758 | 0.033003 | 0.039591 | 0.015447 | 0.036472 | 41.663 | Yes |
| rs2736171 | 6 | 31595487 | G/A | -0.044327 | 0.008623 | 0.034145 | 0.017312 | -0.026108 | 0.016122 | -0.029540 | 0.018253 | 0.036817 | 0.037542 | 0.022365 | 0.034926 | 26.425 | No |
| rs34942621 | 6 | 33646861 | T/C | -0.064512 | 0.012255 | 0.038371 | 0.024579 | 0.055010 | 0.022921 | -0.032108 | 0.025499 | 0.039705 | 0.053049 | 0.024831 | 0.049520 | 27.711 | No |
| rs2797964 | 6 | 34185755 | T/C | -0.092294 | 0.014724 | 0.031515 | 0.029688 | -0.030223 | 0.027123 | 0.006592 | 0.031198 | -0.037847 | 0.063999 | 0.018826 | 0.058501 | 39.291 | Yes |
| rs9401883 | 6 | 126797111 | G/A | 0.040676 | 0.008526 | -0.012483 | 0.017064 | 0.030332 | 0.015634 | -0.013317 | 0.018481 | 0.019333 | 0.037505 | 0.008051 | 0.034060 | 22.761 | No |
| rs6570507 | 6 | 142679572 | A/G | -0.051327 | 0.009060 | -0.051904 | 0.017839 | 0.035117 | 0.016768 | -0.000230 | 0.019183 | 0.031421 | 0.038585 | -0.029518 | 0.036021 | 32.095 | Yes |
| rs798497 | 7 | 2795957 | G/A | -0.050050 | 0.008864 | -0.022422 | 0.017634 | -0.003661 | 0.016585 | -0.011767 | 0.019024 | 0.029391 | 0.038066 | 0.004485 | 0.035948 | 31.882 | Yes |
| rs520161 | 7 | 28210660 | C/T | -0.051040 | 0.009084 | 0.008804 | 0.018014 | -0.009387 | 0.016961 | -0.000018 | 0.019246 | -0.023711 | 0.039250 | 0.020131 | 0.037464 | 31.569 | Yes |
| rs42041 | 7 | 92246744 | G/C | 0.068559 | 0.009616 | -0.010878 | 0.018930 | 0.004470 | 0.017741 | -0.020905 | 0.020334 | -0.015058 | 0.040955 | 0.037804 | 0.038346 | 50.832 | Yes |
| rs12056672 | 8 | 57177012 | A/G | 0.055769 | 0.010036 | -0.027666 | 0.019981 | 0.011443 | 0.018384 | 0.015350 | 0.021521 | -0.056200 | 0.042939 | 0.029248 | 0.039481 | 30.879 | Yes |
| rs17212354 | 8 | 74097990 | C/T | -0.056936 | 0.012416 | 0.048250 | 0.024248 | 0.056857 | 0.022805 | 0.005425 | 0.026394 | 0.027753 | 0.052043 | -0.027340 | 0.049729 | 21.029 | No |
| rs6470764 | 8 | 130725665 | T/C | -0.053513 | 0.010193 | 0.007093 | 0.020210 | 0.000017 | 0.018917 | 0.007341 | 0.021590 | 0.016576 | 0.043849 | -0.038227 | 0.040880 | 27.562 | No |
| rs733254 | 8 | 135638632 | A/C | -0.046067 | 0.009118 | 0.014804 | 0.018248 | 0.024046 | 0.017110 | -0.010318 | 0.019536 | 0.018362 | 0.039516 | -0.005604 | 0.037008 | 25.526 | No |
| rs11144688 | 9 | 78542286 | A/G | -0.064769 | 0.012761 | 0.015153 | 0.024969 | 0.008357 | 0.023520 | 0.012191 | 0.026645 | -0.045849 | 0.053272 | 0.028784 | 0.049729 | 25.761 | No |
| rs2274692 | 9 | 98224360 | G/C | 0.050500 | 0.008903 | 0.012802 | 0.017848 | -0.029045 | 0.016300 | 0.020835 | 0.019383 | -0.031078 | 0.038852 | -0.001080 | 0.035192 | 32.174 | Yes |
| rs7856267 | 9 | 99131139 | C/T | 0.059198 | 0.010707 | -0.025504 | 0.020968 | 0.000653 | 0.019514 | -0.000689 | 0.022927 | -0.023391 | 0.046086 | 0.029122 | 0.042375 | 30.569 | Yes |
| rs12156470 | 9 | 119150166 | G/T | 0.048958 | 0.010494 | -0.072819 | 0.020528 | -0.007287 | 0.019177 | 0.038464 | 0.022748 | -0.111893 | 0.044632 | 0.037958 | 0.041154 | 21.765 | No |
| rs7466269 | 9 | 133464084 | G/A | -0.043940 | 0.008575 | -0.008515 | 0.017133 | 0.030863 | 0.016120 | -0.013030 | 0.018163 | 0.019617 | 0.037113 | 0.014092 | 0.035002 | 26.257 | No |
| rs7092536 | 10 | 81131332 | C/A | -0.043210 | 0.008685 | 0.026210 | 0.017191 | -0.004988 | 0.015697 | 0.022605 | 0.018677 | -0.031132 | 0.036508 | -0.005892 | 0.033323 | 24.753 | No |
| rs10883103 | 10 | 100220280 | G/A | -0.043356 | 0.008957 | 0.053694 | 0.017822 | 0.017831 | 0.016555 | -0.017404 | 0.019370 | 0.029909 | 0.039272 | -0.013104 | 0.036129 | 23.430 | No |
| rs7952436 | 11 | 67024534 | T/C | -0.136669 | 0.014889 | 0.015404 | 0.029136 | 0.036298 | 0.027368 | 0.021779 | 0.031747 | -0.043324 | 0.063298 | -0.016671 | 0.059410 | 84.258 | Yes |
| rs11049681 | 12 | 28661655 | G/A | -0.054792 | 0.008822 | 0.050591 | 0.017538 | -0.024439 | 0.016504 | 0.019813 | 0.018752 | 0.003885 | 0.038160 | -0.037646 | 0.035539 | 38.574 | Yes |
| rs7959830 | 12 | 66347368 | T/G | -0.065009 | 0.008671 | 0.012622 | 0.017417 | -0.001016 | 0.016030 | -0.021320 | 0.018765 | 0.009000 | 0.037290 | 0.009238 | 0.034002 | 56.209 | Yes |
| rs10748128 | 12 | 69827658 | T/G | 0.040045 | 0.008696 | 0.004144 | 0.017185 | -0.010979 | 0.016188 | -0.001247 | 0.018529 | -0.000143 | 0.037641 | 0.005645 | 0.035404 | 21.206 | No |

**Table S441:** Height → Drinks per week (74 SNPs, 30 at the stricter selection threshold) (continued)

| | | | | Exposure | | | | | | Outcome | | | | | | | |
|---|---|---|---|---|---|---|---|---|---|---|---|---|---|---|---|---|---|
| SNP | Chr | Position (bp) | EA/OA | $\hat{\gamma}_o$ | SE | $\hat{\gamma}_f$ | SE | $\hat{\gamma}_m$ | SE | $\hat{\beta}_o$ | SE | $\hat{\beta}_f$ | SE | $\hat{\beta}_m$ | SE | $F$ | Strict |
| rs2072593 | 12 | 93970026 | C/T | 0.056006 | 0.010114 | 0.004051 | 0.020202 | -0.018777 | 0.018881 | -0.018580 | 0.021327 | 0.010401 | 0.043601 | 0.010770 | 0.040200 | 30.664 | Yes |
| rs12829636 | 12 | 94639322 | G/A | 0.085904 | 0.018137 | -0.078389 | 0.035423 | -0.083420 | 0.033679 | -0.005641 | 0.038983 | 0.010460 | 0.076993 | 0.036509 | 0.073683 | 22.433 | No |
| rs10778161 | 12 | 102367384 | G/A | 0.045063 | 0.009394 | -0.016912 | 0.018761 | -0.019555 | 0.017279 | 0.011689 | 0.020310 | -0.032116 | 0.041222 | 0.004021 | 0.037722 | 23.011 | No |
| rs4942901 | 13 | 50548415 | T/C | 0.055032 | 0.009617 | -0.027043 | 0.019577 | 0.003686 | 0.017854 | 0.010353 | 0.020796 | 0.012169 | 0.042051 | -0.025952 | 0.038478 | 32.745 | Yes |
| rs2295164 | 14 | 92450384 | T/C | -0.047776 | 0.008496 | 0.041482 | 0.016798 | -0.001718 | 0.015497 | -0.002070 | 0.018568 | 0.027897 | 0.036715 | -0.034193 | 0.033768 | 31.622 | Yes |
| rs12592845 | 15 | 48684958 | T/C | -0.067784 | 0.014536 | 0.022943 | 0.028821 | 0.039249 | 0.026937 | 0.021463 | 0.030778 | -0.072645 | 0.063001 | 0.002383 | 0.059505 | 21.745 | No |
| rs35874463 | 15 | 67457698 | G/A | 0.080600 | 0.017213 | 0.001369 | 0.035040 | 0.012272 | 0.033075 | 0.005830 | 0.036190 | 0.002267 | 0.072834 | -0.001309 | 0.069839 | 21.926 | No |
| rs5742915 | 15 | 74336633 | C/T | 0.039501 | 0.008262 | -0.007920 | 0.016312 | -0.002092 | 0.015112 | 0.017983 | 0.017470 | -0.032734 | 0.035138 | 0.020480 | 0.032703 | 22.858 | No |
| rs4842838 | 15 | 84582124 | T/G | 0.056720 | 0.008263 | 0.015479 | 0.016357 | -0.026576 | 0.015346 | -0.004065 | 0.017455 | -0.008563 | 0.034806 | 0.020175 | 0.032656 | 47.119 | Yes |
| rs1516796 | 15 | 89353798 | A/C | 0.039288 | 0.008578 | -0.001272 | 0.016858 | -0.009328 | 0.015517 | 0.009232 | 0.018397 | 0.012638 | 0.036919 | -0.021700 | 0.033741 | 20.977 | No |
| rs28407189 | 15 | 89400680 | G/A | -0.138346 | 0.023735 | 0.047370 | 0.048157 | -0.080222 | 0.045666 | -0.115426 | 0.048230 | 0.029969 | 0.105122 | 0.236174 | 0.102611 | 33.975 | Yes |
| rs12148547 | 15 | 89446301 | A/G | -0.047538 | 0.009420 | 0.054422 | 0.018609 | -0.003463 | 0.017088 | 0.033151 | 0.020151 | -0.046889 | 0.040332 | -0.024107 | 0.036998 | 25.467 | No |
| rs2871865 | 15 | 99194896 | G/C | -0.075896 | 0.012901 | 0.012448 | 0.025747 | 0.012762 | 0.023822 | 0.027697 | 0.026900 | 0.021947 | 0.055261 | -0.087583 | 0.050481 | 34.609 | Yes |
| rs72755233 | 15 | 100692953 | A/G | -0.067792 | 0.012990 | 0.013854 | 0.025788 | -0.057035 | 0.024164 | 0.034353 | 0.027875 | -0.081083 | 0.056165 | 0.009863 | 0.052344 | 27.236 | No |
| rs78008686 | 16 | 71455088 | T/C | 0.096667 | 0.019265 | -0.143425 | 0.037455 | -0.004307 | 0.035298 | -0.009467 | 0.041634 | -0.122252 | 0.083582 | 0.152338 | 0.079275 | 25.178 | No |
| rs542939 | 17 | 27889986 | C/T | 0.046985 | 0.008690 | -0.024395 | 0.017121 | -0.006971 | 0.015956 | -0.003895 | 0.018242 | 0.003695 | 0.036394 | -0.003418 | 0.033749 | 29.233 | No |
| rs7405472 | 17 | 43222942 | C/G | -0.044347 | 0.009106 | 0.002892 | 0.018116 | 0.025140 | 0.016732 | -0.045048 | 0.019678 | 0.035352 | 0.039144 | 0.054718 | 0.036346 | 23.718 | No |
| rs9905385 | 17 | 59498250 | G/A | -0.063253 | 0.009021 | 0.017280 | 0.017817 | 0.008655 | 0.016324 | -0.003307 | 0.019450 | 0.004677 | 0.039138 | 0.000693 | 0.035598 | 49.165 | Yes |
| rs2854201 | 17 | 61947754 | A/G | 0.053546 | 0.009413 | -0.002523 | 0.018641 | -0.004038 | 0.017185 | 0.003419 | 0.020186 | -0.005095 | 0.040368 | 0.008734 | 0.036973 | 32.359 | Yes |
| rs35699973 | 18 | 20726731 | A/G | 0.059643 | 0.010361 | -0.014914 | 0.020965 | 0.038472 | 0.019123 | -0.024096 | 0.022363 | 0.021605 | 0.045814 | 0.012502 | 0.041608 | 33.137 | Yes |
| rs6054427 | 20 | 6635266 | A/G | -0.047730 | 0.008766 | 0.028634 | 0.017591 | -0.028130 | 0.016171 | -0.004713 | 0.019073 | 0.036720 | 0.038666 | -0.015731 | 0.035537 | 29.647 | No |
| rs143384 | 20 | 34025756 | G/A | 0.068549 | 0.008393 | 0.024968 | 0.016895 | 0.015584 | 0.015716 | 0.022343 | 0.017821 | -0.050675 | 0.036463 | 0.019106 | 0.034011 | 66.706 | Yes |
| rs3827339 | 22 | 33113688 | C/A | -0.052710 | 0.011359 | 0.030721 | 0.022258 | 0.022464 | 0.020529 | 0.059961 | 0.024418 | -0.059704 | 0.047998 | -0.060226 | 0.044862 | 21.533 | No |
| rs112004665 | 22 | 43637078 | T/C | -0.068016 | 0.013478 | 0.052076 | 0.026973 | 0.074933 | 0.024873 | -0.016163 | 0.028854 | 0.131858 | 0.059060 | -0.075540 | 0.053948 | 25.467 | No |

**Table S442:** Height $\rightarrow$ Eczema (74 SNPs, 30 at the stricter selection threshold)

| | | | | Exposure | | | | | | Outcome | | | | | | | |
|---|---|---|---|---|---|---|---|---|---|---|---|---|---|---|---|---|---|
| SNP | Chr | Position (bp) | EA/OA | $\hat{\gamma}_o$ | SE | $\hat{\gamma}_f$ | SE | $\hat{\gamma}_m$ | SE | $\hat{\beta}_o$ | SE | $\hat{\beta}_f$ | SE | $\hat{\beta}_m$ | SE | $F$ | Strict |
| rs721651 | 1 | 41563329 | C/A | -0.060690 | 0.010260 | 0.021075 | 0.020269 | 0.009006 | 0.018653 | -0.002106 | 0.002307 | -0.001416 | 0.004621 | 0.003714 | 0.004212 | 34.990 | Yes |
| rs945748 | 1 | 103483514 | T/C | -0.043491 | 0.008968 | 0.032649 | 0.017922 | 0.007728 | 0.016822 | -0.001477 | 0.002005 | 0.003430 | 0.004071 | 0.001863 | 0.003785 | 23.518 | No |
| rs61806196 | 1 | 119439951 | T/C | -0.108824 | 0.023418 | 0.122363 | 0.044189 | 0.012165 | 0.042512 | -0.001861 | 0.005211 | 0.007989 | 0.009997 | -0.004694 | 0.009617 | 21.595 | No |
| rs60077625 | 1 | 172098794 | A/G | 0.042251 | 0.009131 | 0.001804 | 0.017959 | -0.006785 | 0.016514 | -0.000011 | 0.002075 | 0.001945 | 0.004093 | -0.003257 | 0.003707 | 21.411 | No |
| rs12048049 | 1 | 218597297 | G/C | 0.048280 | 0.009447 | 0.001287 | 0.018748 | -0.017350 | 0.017264 | -0.001896 | 0.002141 | -0.000570 | 0.004292 | 0.004400 | 0.003923 | 26.118 | No |
| rs6720580 | 2 | 25270433 | C/T | 0.048594 | 0.008610 | -0.012745 | 0.017340 | -0.013117 | 0.015801 | -0.000883 | 0.001967 | -0.004045 | 0.003938 | 0.005981 | 0.003559 | 31.854 | Yes |
| rs3791679 | 2 | 56096892 | G/A | -0.072348 | 0.009832 | 0.016294 | 0.019742 | -0.021444 | 0.018310 | -0.002235 | 0.002190 | 0.002157 | 0.004447 | 0.001630 | 0.004106 | 54.146 | Yes |
| rs114707893 | 2 | 97566051 | T/C | -0.136710 | 0.026858 | 0.077278 | 0.052821 | 0.043739 | 0.049385 | -0.003433 | 0.005929 | -0.011830 | 0.011832 | 0.021056 | 0.010929 | 25.909 | No |
| rs921968 | 2 | 219272294 | T/G | 0.041795 | 0.008377 | -0.035530 | 0.016719 | 0.006683 | 0.015546 | -0.003665 | 0.001864 | 0.003704 | 0.003783 | 0.004182 | 0.003494 | 24.893 | No |
| rs55733211 | 2 | 220177603 | A/G | -0.156139 | 0.029340 | 0.085349 | 0.058089 | 0.045943 | 0.054644 | 0.003535 | 0.006592 | -0.013352 | 0.013179 | 0.007183 | 0.012244 | 28.321 | No |
| rs34855814 | 2 | 239795107 | T/C | -0.039908 | 0.008320 | 0.040431 | 0.016253 | 0.024668 | 0.015312 | -0.002085 | 0.001855 | 0.001052 | 0.003682 | 0.003406 | 0.003454 | 23.008 | No |
| rs2012641 | 3 | 37945154 | T/C | 0.054520 | 0.011421 | -0.023254 | 0.022455 | -0.060421 | 0.020938 | -0.003786 | 0.002568 | 0.007668 | 0.005118 | 0.001883 | 0.004720 | 22.788 | No |
| rs2564923 | 3 | 53103262 | G/A | -0.042782 | 0.008706 | 0.009493 | 0.017220 | 0.007710 | 0.015770 | 0.002335 | 0.001977 | -0.004096 | 0.003938 | 0.000038 | 0.003562 | 24.148 | No |
| rs6764764 | 3 | 134331167 | T/C | -0.041979 | 0.008785 | 0.006804 | 0.017523 | 0.036372 | 0.016148 | -0.000110 | 0.001997 | 0.003974 | 0.003991 | -0.003799 | 0.003631 | 22.834 | No |
| rs1344672 | 3 | 141125705 | G/C | 0.059563 | 0.008262 | 0.014313 | 0.016500 | 0.033567 | 0.015636 | -0.001221 | 0.001837 | 0.003352 | 0.003710 | -0.001540 | 0.003492 | 51.974 | Yes |
| rs764129 | 3 | 185547917 | T/C | 0.045099 | 0.008705 | -0.031237 | 0.017467 | -0.001044 | 0.015884 | -0.000213 | 0.001988 | 0.001419 | 0.003998 | -0.000827 | 0.003593 | 26.841 | No |
| rs13103931 | 4 | 17892400 | G/T | -0.073771 | 0.012267 | -0.018240 | 0.024278 | -0.002452 | 0.022291 | -0.002595 | 0.002770 | 0.002930 | 0.005491 | 0.001847 | 0.005016 | 36.166 | Yes |
| rs17720753 | 4 | 145578667 | C/T | 0.053938 | 0.008346 | -0.001731 | 0.016435 | 0.000215 | 0.015435 | -0.000578 | 0.001854 | 0.004701 | 0.003721 | -0.002943 | 0.003467 | 41.767 | Yes |
| rs35568075 | 4 | 172998242 | G/A | -0.040303 | 0.008647 | 0.017321 | 0.017268 | 0.055976 | 0.015902 | 0.001574 | 0.001969 | -0.005248 | 0.003942 | 0.000894 | 0.003594 | 21.724 | No |
| rs3846512 | 5 | 55022038 | C/T | -0.045433 | 0.008757 | 0.016547 | 0.017284 | 0.009777 | 0.015852 | 0.000890 | 0.001996 | 0.002560 | 0.003956 | -0.004329 | 0.003591 | 26.917 | No |
| rs4916664 | 5 | 88306561 | T/C | -0.043319 | 0.008566 | 0.013542 | 0.016923 | 0.014648 | 0.015502 | 0.002418 | 0.001952 | -0.003973 | 0.003866 | 0.000445 | 0.003496 | 25.574 | No |
| rs74528835 | 5 | 122028219 | G/A | -0.097937 | 0.021368 | 0.043307 | 0.042596 | 0.118188 | 0.041032 | -0.008070 | 0.004777 | 0.014031 | 0.009790 | -0.000706 | 0.009315 | 21.007 | No |
| rs56083751 | 5 | 131664638 | A/T | 0.039877 | 0.008583 | -0.001561 | 0.016903 | -0.003583 | 0.015535 | -0.002185 | 0.001952 | -0.000868 | 0.003856 | 0.002545 | 0.003492 | 21.586 | No |
| rs888678 | 5 | 134409321 | A/G | -0.039791 | 0.008438 | 0.025467 | 0.016690 | 0.008320 | 0.015667 | -0.002232 | 0.001869 | 0.001577 | 0.003771 | 0.002563 | 0.003524 | 22.238 | No |
| rs12198986 | 6 | 7720059 | A/G | 0.050642 | 0.008236 | -0.015788 | 0.016384 | 0.010015 | 0.015301 | -0.002708 | 0.001835 | 0.011868 | 0.003705 | -0.004972 | 0.003444 | 37.808 | Yes |

**Table S442:** Height $\rightarrow$ Eczema (74 SNPs, 30 at the stricter selection threshold) (continued)

| | | | | Exposure | | | | | | Outcome | | | | | | | |
|---|---|---|---|---|---|---|---|---|---|---|---|---|---|---|---|---|---|
| SNP | Chr | Position (bp) | EA/OA | $\hat{\gamma}_o$ | SE | $\hat{\gamma}_f$ | SE | $\hat{\gamma}_m$ | SE | $\hat{\beta}_o$ | SE | $\hat{\beta}_f$ | SE | $\hat{\beta}_m$ | SE | $F$ | Strict |
| rs41271299 | 6 | 19839415 | T/C | 0.118654 | 0.018661 | 0.001657 | 0.036630 | 0.023292 | 0.034846 | 0.002691 | 0.004141 | 0.003198 | 0.008197 | -0.004549 | 0.007735 | 40.429 | Yes |
| rs7766641 | 6 | 26184102 | A/G | -0.060900 | 0.009435 | -0.030328 | 0.018715 | 0.025731 | 0.017390 | 0.002415 | 0.002097 | 0.001234 | 0.004220 | -0.005796 | 0.003910 | 41.663 | Yes |
| rs2736171 | 6 | 31595487 | G/A | -0.044327 | 0.008623 | 0.034145 | 0.017312 | -0.026108 | 0.016122 | -0.000262 | 0.001928 | -0.000612 | 0.003936 | 0.000604 | 0.003641 | 26.425 | No |
| rs34942621 | 6 | 33646861 | T/C | -0.064512 | 0.012255 | 0.038371 | 0.024579 | 0.055010 | 0.022921 | 0.004140 | 0.002711 | -0.003111 | 0.005524 | -0.004721 | 0.005119 | 27.711 | No |
| rs2797964 | 6 | 34185755 | T/C | -0.092294 | 0.014724 | 0.031515 | 0.029688 | -0.030223 | 0.027123 | -0.001259 | 0.003277 | 0.012194 | 0.006651 | -0.010109 | 0.006045 | 39.291 | Yes |
| rs9401883 | 6 | 126797111 | G/A | 0.040676 | 0.008526 | -0.012483 | 0.017064 | 0.030332 | 0.015634 | 0.001651 | 0.001940 | -0.000297 | 0.003903 | -0.001036 | 0.003550 | 22.761 | No |
| rs6570507 | 6 | 142679572 | A/G | -0.051327 | 0.009060 | -0.051904 | 0.017839 | 0.035117 | 0.016768 | -0.000840 | 0.002012 | -0.000829 | 0.004034 | 0.002641 | 0.003760 | 32.095 | Yes |
| rs798497 | 7 | 2795957 | G/A | -0.050050 | 0.008864 | -0.022422 | 0.017634 | -0.003661 | 0.016585 | 0.002172 | 0.001982 | -0.002497 | 0.003988 | -0.002077 | 0.003718 | 31.882 | Yes |
| rs520161 | 7 | 28210660 | C/T | -0.051040 | 0.009084 | 0.008804 | 0.018014 | -0.009387 | 0.016961 | -0.002730 | 0.002013 | 0.006135 | 0.004073 | -0.000237 | 0.003797 | 31.569 | Yes |
| rs42041 | 7 | 92246744 | G/C | 0.068559 | 0.009616 | -0.010878 | 0.018930 | 0.004470 | 0.017741 | 0.000273 | 0.002133 | -0.010652 | 0.004279 | 0.011267 | 0.003976 | 50.832 | Yes |
| rs12056672 | 8 | 57177012 | A/G | 0.055769 | 0.010036 | -0.027666 | 0.019981 | 0.011443 | 0.018384 | 0.002595 | 0.002274 | 0.000710 | 0.004538 | -0.006256 | 0.004132 | 30.879 | Yes |
| rs17212354 | 8 | 74097990 | C/T | -0.056936 | 0.012416 | 0.048250 | 0.024248 | 0.056857 | 0.022805 | 0.001198 | 0.002789 | -0.002869 | 0.005517 | -0.000917 | 0.005139 | 21.029 | No |
| rs6470764 | 8 | 130725665 | T/C | -0.053513 | 0.010193 | 0.007093 | 0.020210 | 0.000017 | 0.018917 | 0.002244 | 0.002272 | -0.009009 | 0.004579 | 0.002557 | 0.004261 | 27.562 | No |
| rs733254 | 8 | 135638632 | A/C | -0.046067 | 0.009118 | 0.014804 | 0.018248 | 0.024046 | 0.017110 | -0.000943 | 0.002031 | 0.000915 | 0.004144 | 0.001038 | 0.003853 | 25.526 | No |
| rs11144688 | 9 | 78542286 | A/G | -0.064769 | 0.012761 | 0.015153 | 0.024969 | 0.008357 | 0.023520 | 0.006588 | 0.002826 | -0.011196 | 0.005648 | -0.000241 | 0.005283 | 25.761 | No |
| rs2274692 | 9 | 98224360 | G/C | 0.050500 | 0.008903 | 0.012802 | 0.017848 | -0.029045 | 0.016300 | -0.001025 | 0.002025 | 0.002540 | 0.004095 | 0.000638 | 0.003709 | 32.174 | Yes |
| rs7856267 | 9 | 99131139 | C/T | 0.059198 | 0.010707 | -0.025504 | 0.020968 | 0.000653 | 0.019514 | -0.003575 | 0.002407 | 0.003313 | 0.004771 | 0.002767 | 0.004376 | 30.569 | Yes |
| rs12156470 | 9 | 119150166 | G/T | 0.048958 | 0.010494 | -0.072819 | 0.020528 | -0.007287 | 0.019177 | -0.000515 | 0.002384 | -0.001367 | 0.004713 | 0.003437 | 0.004339 | 21.765 | No |
| rs7466269 | 9 | 133464084 | G/A | -0.043940 | 0.008575 | -0.008515 | 0.017133 | 0.030863 | 0.016120 | 0.000455 | 0.001908 | -0.002387 | 0.003863 | 0.001914 | 0.003596 | 26.257 | No |
| rs7092536 | 10 | 81131332 | C/A | -0.043210 | 0.008685 | 0.026210 | 0.017191 | -0.004988 | 0.015697 | 0.001008 | 0.001967 | 0.000901 | 0.003903 | -0.002447 | 0.003538 | 24.753 | No |
| rs10883103 | 10 | 100220280 | G/A | -0.043356 | 0.008957 | 0.053694 | 0.017822 | 0.017831 | 0.016555 | -0.001642 | 0.002034 | 0.007859 | 0.004052 | -0.005174 | 0.003717 | 23.430 | No |
| rs7952436 | 11 | 67024534 | T/C | -0.136669 | 0.014889 | 0.015404 | 0.029136 | 0.036298 | 0.027368 | 0.005341 | 0.003337 | -0.012444 | 0.006625 | 0.003139 | 0.006177 | 84.258 | Yes |
| rs11049681 | 12 | 28661655 | G/A | -0.054792 | 0.008822 | 0.050591 | 0.017538 | -0.024439 | 0.016504 | -0.001443 | 0.001964 | 0.000839 | 0.003982 | 0.002190 | 0.003718 | 38.574 | Yes |
| rs7959830 | 12 | 66347368 | T/G | -0.065009 | 0.008671 | 0.012622 | 0.017417 | -0.001016 | 0.016030 | -0.002953 | 0.001975 | -0.001271 | 0.003961 | 0.005684 | 0.003609 | 56.209 | Yes |
| rs10748128 | 12 | 69827658 | T/G | 0.040045 | 0.008696 | 0.004144 | 0.017185 | -0.010979 | 0.016188 | 0.001024 | 0.001933 | -0.001021 | 0.003906 | -0.000700 | 0.003661 | 21.206 | No |

**Table S442:** Height $\rightarrow$ Eczema (74 SNPs, 30 at the stricter selection threshold) (continued)

| | | | | Exposure | | | | | | Outcome | | | | | | | |
|---|---|---|---|---|---|---|---|---|---|---|---|---|---|---|---|---|---|
| SNP | Chr | Position (bp) | EA/OA | $\hat{\gamma}_o$ | SE | $\hat{\gamma}_f$ | SE | $\hat{\gamma}_m$ | SE | $\hat{\beta}_o$ | SE | $\hat{\beta}_f$ | SE | $\hat{\beta}_m$ | SE | $F$ | Strict |
| rs2072593 | 12 | 93970026 | C/T | 0.056006 | 0.010114 | 0.004051 | 0.020202 | -0.018777 | 0.018881 | -0.002255 | 0.002254 | 0.002632 | 0.004581 | 0.000839 | 0.004254 | 30.664 | Yes |
| rs12829636 | 12 | 94639322 | G/A | 0.085904 | 0.018137 | -0.078389 | 0.035423 | -0.083420 | 0.033679 | 0.006366 | 0.004048 | -0.003637 | 0.007966 | -0.009419 | 0.007500 | 22.433 | No |
| rs10778161 | 12 | 102367384 | G/A | 0.045063 | 0.009394 | -0.016912 | 0.018761 | -0.019555 | 0.017279 | 0.001560 | 0.002140 | 0.002849 | 0.004314 | -0.004955 | 0.003931 | 23.011 | No |
| rs4942901 | 13 | 50548415 | T/C | 0.055032 | 0.009617 | -0.027043 | 0.019577 | 0.003686 | 0.017854 | 0.001836 | 0.002183 | -0.002293 | 0.004464 | 0.000045 | 0.004044 | 32.745 | Yes |
| rs2295164 | 14 | 92450384 | T/C | -0.047776 | 0.008496 | 0.041482 | 0.016798 | -0.001718 | 0.015497 | 0.000587 | 0.001942 | -0.000436 | 0.003844 | -0.001152 | 0.003498 | 31.622 | Yes |
| rs12592845 | 15 | 48684958 | T/C | -0.067784 | 0.014536 | 0.022943 | 0.028821 | 0.039249 | 0.026937 | -0.004496 | 0.003229 | 0.005581 | 0.006500 | 0.001545 | 0.006026 | 21.745 | No |
| rs35874463 | 15 | 67457698 | G/A | 0.080600 | 0.017213 | 0.001369 | 0.035040 | 0.012272 | 0.033075 | 0.001390 | 0.003822 | -0.000837 | 0.007836 | -0.003143 | 0.007366 | 21.926 | No |
| rs5742915 | 15 | 74336633 | C/T | 0.039501 | 0.008262 | -0.007920 | 0.016312 | -0.002092 | 0.015112 | -0.000540 | 0.001847 | 0.000983 | 0.003694 | -0.000663 | 0.003407 | 22.858 | No |
| rs4842838 | 15 | 84582124 | T/G | 0.056720 | 0.008263 | 0.015479 | 0.016357 | -0.026576 | 0.015346 | 0.001351 | 0.001837 | -0.004230 | 0.003695 | 0.001301 | 0.003446 | 47.119 | Yes |
| rs1516796 | 15 | 89353798 | A/C | 0.039288 | 0.008578 | -0.001272 | 0.016858 | -0.009328 | 0.015517 | -0.000521 | 0.001951 | -0.001887 | 0.003852 | 0.003899 | 0.003498 | 20.977 | No |
| rs28407189 | 15 | 89400680 | G/A | -0.138346 | 0.023735 | 0.047370 | 0.048157 | -0.080222 | 0.045666 | 0.003399 | 0.005324 | 0.009639 | 0.010817 | -0.012547 | 0.010165 | 33.975 | Yes |
| rs12148547 | 15 | 89446301 | A/G | -0.047538 | 0.009420 | 0.054422 | 0.018609 | -0.003463 | 0.017088 | -0.000351 | 0.002132 | 0.002199 | 0.004252 | -0.000842 | 0.003868 | 25.467 | No |
| rs2871865 | 15 | 99194896 | G/C | -0.075896 | 0.012901 | 0.012448 | 0.025747 | 0.012762 | 0.023822 | -0.003590 | 0.002871 | 0.007995 | 0.005805 | -0.002281 | 0.005334 | 34.609 | Yes |
| rs72755233 | 15 | 100692953 | A/G | -0.067792 | 0.012990 | 0.013854 | 0.025788 | -0.057035 | 0.024164 | -0.000574 | 0.002875 | -0.001920 | 0.005785 | 0.002244 | 0.005416 | 27.236 | No |
| rs78008686 | 16 | 71455088 | T/C | 0.096667 | 0.019265 | -0.143425 | 0.037455 | -0.004307 | 0.035298 | 0.004438 | 0.004285 | -0.011729 | 0.008447 | 0.005689 | 0.007920 | 25.178 | No |
| rs542939 | 17 | 27889986 | C/T | 0.046985 | 0.008690 | -0.024395 | 0.017121 | -0.006971 | 0.015956 | -0.002396 | 0.001936 | 0.001939 | 0.003903 | 0.000971 | 0.003607 | 29.233 | No |
| rs7405472 | 17 | 43222942 | C/G | -0.044347 | 0.009106 | 0.002892 | 0.018116 | 0.025140 | 0.016732 | 0.003274 | 0.002072 | 0.002014 | 0.004140 | -0.008433 | 0.003777 | 23.718 | No |
| rs9905385 | 17 | 59498250 | G/A | -0.063253 | 0.009021 | 0.017280 | 0.017817 | 0.008655 | 0.016324 | -0.000347 | 0.002050 | -0.001326 | 0.004072 | 0.002299 | 0.003682 | 49.165 | Yes |
| rs2854201 | 17 | 61947754 | A/G | 0.053546 | 0.009413 | -0.002523 | 0.018641 | -0.004038 | 0.017185 | 0.001507 | 0.002131 | -0.008379 | 0.004215 | 0.006191 | 0.003845 | 32.359 | Yes |
| rs35699973 | 18 | 20726731 | A/G | 0.059643 | 0.010361 | -0.014914 | 0.020965 | 0.038472 | 0.019123 | 0.001132 | 0.002332 | -0.005227 | 0.004759 | 0.003649 | 0.004308 | 33.137 | Yes |
| rs6054427 | 20 | 6635266 | A/G | -0.047730 | 0.008766 | 0.028634 | 0.017591 | -0.028130 | 0.016171 | 0.001602 | 0.001999 | -0.004657 | 0.004011 | 0.001546 | 0.003645 | 29.647 | No |
| rs143384 | 20 | 34025756 | G/A | 0.068549 | 0.008393 | 0.024968 | 0.016895 | 0.015584 | 0.015716 | 0.001503 | 0.001869 | -0.003357 | 0.003826 | 0.000079 | 0.003553 | 66.706 | Yes |
| rs3827339 | 22 | 33113688 | C/A | -0.052710 | 0.011359 | 0.030721 | 0.022258 | 0.022464 | 0.020529 | 0.002351 | 0.002566 | -0.003163 | 0.005085 | -0.002156 | 0.004651 | 21.533 | No |
| rs112004665 | 22 | 43637078 | T/C | -0.068016 | 0.013478 | 0.052076 | 0.026973 | 0.074933 | 0.024873 | -0.002827 | 0.003045 | 0.001489 | 0.006126 | 0.002270 | 0.005608 | 25.467 | No |

**Table S443:** Height → Educational attainment (74 SNPs, 30 at the stricter selection threshold)

| | | | | Exposure | | | | | | Outcome | | | | | | | |
|---|---|---|---|---|---|---|---|---|---|---|---|---|---|---|---|---|---|
| SNP | Chr | Position (bp) | EA/OA | $\hat{\gamma}_o$ | SE | $\hat{\gamma}_f$ | SE | $\hat{\gamma}_m$ | SE | $\hat{\beta}_o$ | SE | $\hat{\beta}_f$ | SE | $\hat{\beta}_m$ | SE | $F$ | Strict |
| rs721651 | 1 | 41563329 | C/A | -0.060690 | 0.010260 | 0.021075 | 0.020269 | 0.009006 | 0.018653 | 0.005226 | 0.011368 | -0.027278 | 0.022717 | 0.015378 | 0.020853 | 34.990 | Yes |
| rs945748 | 1 | 103483514 | T/C | -0.043491 | 0.008968 | 0.032649 | 0.017922 | 0.007728 | 0.016822 | -0.006833 | 0.009921 | -0.009499 | 0.020004 | 0.006560 | 0.018733 | 23.518 | No |
| rs61806196 | 1 | 119439951 | T/C | -0.108824 | 0.023418 | 0.122363 | 0.044189 | 0.012165 | 0.042512 | -0.021838 | 0.025875 | 0.117355 | 0.049116 | -0.074887 | 0.047191 | 21.595 | No |
| rs60077625 | 1 | 172098794 | A/G | 0.042251 | 0.009131 | 0.001804 | 0.017959 | -0.006785 | 0.016514 | -0.008681 | 0.010155 | 0.001212 | 0.020157 | 0.010765 | 0.018443 | 21.411 | No |
| rs12048049 | 1 | 218597297 | G/C | 0.048280 | 0.009447 | 0.001287 | 0.018748 | -0.017350 | 0.017264 | 0.003175 | 0.010488 | -0.003785 | 0.021018 | -0.005107 | 0.019307 | 26.118 | No |
| rs6720580 | 2 | 25270433 | C/T | 0.048594 | 0.008610 | -0.012745 | 0.017340 | -0.013117 | 0.015801 | 0.018054 | 0.009581 | -0.008816 | 0.019394 | -0.030856 | 0.017627 | 31.854 | Yes |
| rs3791679 | 2 | 56096892 | G/A | -0.072348 | 0.009832 | 0.016294 | 0.019742 | -0.021444 | 0.018310 | 0.004888 | 0.010866 | 0.000427 | 0.022052 | -0.011396 | 0.020416 | 54.146 | Yes |
| rs114707893 | 2 | 97566051 | T/C | -0.136710 | 0.026858 | 0.077278 | 0.052821 | 0.043739 | 0.049385 | -0.022639 | 0.029626 | 0.057017 | 0.059093 | -0.062610 | 0.054975 | 25.909 | No |
| rs921968 | 2 | 219272294 | T/G | 0.041795 | 0.008377 | -0.035530 | 0.016719 | 0.006683 | 0.015546 | 0.006085 | 0.009259 | 0.014584 | 0.018679 | -0.009408 | 0.017334 | 24.893 | No |
| rs55733211 | 2 | 220177603 | A/G | -0.156139 | 0.029340 | 0.085349 | 0.058089 | 0.045943 | 0.054644 | 0.016718 | 0.032548 | 0.036754 | 0.064918 | -0.069600 | 0.060901 | 28.321 | No |
| rs34855814 | 2 | 239795107 | T/C | -0.039908 | 0.008320 | 0.040431 | 0.016253 | 0.024668 | 0.015312 | -0.004192 | 0.009207 | 0.003903 | 0.018179 | 0.007071 | 0.017087 | 23.008 | No |
| rs2012641 | 3 | 37945154 | T/C | 0.054520 | 0.011421 | -0.023254 | 0.022455 | -0.060421 | 0.020938 | -0.000686 | 0.012662 | 0.019938 | 0.025186 | -0.014900 | 0.023396 | 22.788 | No |
| rs2564923 | 3 | 53103262 | G/A | -0.042782 | 0.008706 | 0.009493 | 0.017220 | 0.007710 | 0.015770 | -0.007122 | 0.009672 | -0.001218 | 0.019294 | -0.008348 | 0.017617 | 24.148 | No |
| rs6764764 | 3 | 134331167 | T/C | -0.041979 | 0.008785 | 0.006804 | 0.017523 | 0.036372 | 0.016148 | -0.017004 | 0.009767 | 0.032335 | 0.019651 | 0.004703 | 0.018047 | 22.834 | No |
| rs1344672 | 3 | 141125705 | G/C | 0.059563 | 0.008262 | 0.014313 | 0.016500 | 0.033567 | 0.015636 | -0.013341 | 0.009131 | 0.044971 | 0.018437 | 0.000850 | 0.017430 | 51.974 | Yes |
| rs764129 | 3 | 185547917 | T/C | 0.045099 | 0.008705 | -0.031237 | 0.017467 | -0.001044 | 0.015884 | 0.008971 | 0.009694 | -0.010296 | 0.019575 | -0.014120 | 0.017740 | 26.841 | No |
| rs13103931 | 4 | 17892400 | G/T | -0.073771 | 0.012267 | -0.018240 | 0.024278 | -0.002452 | 0.022291 | 0.000594 | 0.013623 | -0.033236 | 0.027142 | -0.003170 | 0.024885 | 36.166 | Yes |
| rs17720753 | 4 | 145578667 | C/T | 0.053938 | 0.008346 | -0.001731 | 0.016435 | 0.000215 | 0.015435 | 0.008773 | 0.009213 | -0.031307 | 0.018383 | 0.021855 | 0.017222 | 41.767 | Yes |
| rs35568075 | 4 | 172998242 | G/A | -0.040303 | 0.008647 | 0.017321 | 0.017268 | 0.055976 | 0.015902 | -0.006500 | 0.009609 | 0.006056 | 0.019352 | -0.005945 | 0.017768 | 21.724 | No |
| rs3846512 | 5 | 55022038 | C/T | -0.045433 | 0.008757 | 0.016547 | 0.017284 | 0.009777 | 0.015852 | -0.001577 | 0.009722 | -0.001128 | 0.019360 | -0.014338 | 0.017711 | 26.917 | No |
| rs4916664 | 5 | 88306561 | T/C | -0.043319 | 0.008566 | 0.013542 | 0.016923 | 0.014648 | 0.015502 | 0.006406 | 0.009517 | 0.003344 | 0.018963 | -0.001660 | 0.017310 | 25.574 | No |
| rs74528835 | 5 | 122028219 | G/A | -0.097937 | 0.021368 | 0.043307 | 0.042596 | 0.118188 | 0.041032 | -0.018665 | 0.023544 | -0.012646 | 0.047717 | 0.051021 | 0.045746 | 21.007 | No |
| rs56083751 | 5 | 131664638 | A/T | 0.039877 | 0.008583 | -0.001561 | 0.016903 | -0.003583 | 0.015535 | -0.015932 | 0.009537 | 0.024892 | 0.018941 | 0.002639 | 0.017323 | 21.586 | No |
| rs888678 | 5 | 134409321 | A/G | -0.039791 | 0.008438 | 0.025467 | 0.016690 | 0.008320 | 0.015667 | -0.009455 | 0.009316 | -0.000688 | 0.018661 | 0.016802 | 0.017480 | 22.238 | No |
| rs12198986 | 6 | 7720059 | A/G | 0.050642 | 0.008236 | -0.015788 | 0.016384 | 0.010015 | 0.015301 | -0.013939 | 0.009102 | 0.036282 | 0.018302 | -0.000619 | 0.017066 | 37.808 | Yes |

**Table S443:** Height $\rightarrow$ Educational attainment (74 SNPs, 30 at the stricter selection threshold) (continued)

| | | | | Exposure | | | | | | Outcome | | | | | | | |
|---|---|---|---|---|---|---|---|---|---|---|---|---|---|---|---|---|---|
| SNP | Chr | Position (bp) | EA/OA | $\hat{\gamma}_o$ | SE | $\hat{\gamma}_f$ | SE | $\hat{\gamma}_m$ | SE | $\hat{\beta}_o$ | SE | $\hat{\beta}_f$ | SE | $\hat{\beta}_m$ | SE | $F$ | Strict |
| rs41271299 | 6 | 19839415 | T/C | 0.118654 | 0.018661 | 0.001657 | 0.036630 | 0.023292 | 0.034846 | 0.004143 | 0.020599 | -0.027516 | 0.040908 | 0.024198 | 0.038810 | 40.429 | Yes |
| rs7766641 | 6 | 26184102 | A/G | -0.060900 | 0.009435 | -0.030328 | 0.018715 | 0.025731 | 0.017390 | 0.012541 | 0.010427 | 0.009221 | 0.020896 | 0.007306 | 0.019403 | 41.663 | Yes |
| rs2736171 | 6 | 31595487 | G/A | -0.044327 | 0.008623 | 0.034145 | 0.017312 | -0.026108 | 0.016122 | -0.012110 | 0.009541 | -0.012671 | 0.019395 | 0.008450 | 0.018016 | 26.425 | No |
| rs34942621 | 6 | 33646861 | T/C | -0.064512 | 0.012255 | 0.038371 | 0.024579 | 0.055010 | 0.022921 | -0.006403 | 0.013538 | -0.019253 | 0.027490 | 0.031857 | 0.025595 | 27.711 | No |
| rs2797964 | 6 | 34185755 | T/C | -0.092294 | 0.014724 | 0.031515 | 0.029688 | -0.030223 | 0.027123 | 0.001995 | 0.016298 | 0.069060 | 0.033047 | -0.047062 | 0.030145 | 39.291 | Yes |
| rs9401883 | 6 | 126797111 | G/A | 0.040676 | 0.008526 | -0.012483 | 0.017064 | 0.030332 | 0.015634 | 0.006046 | 0.009482 | 0.017629 | 0.019144 | -0.006356 | 0.017495 | 22.761 | No |
| rs6570507 | 6 | 142679572 | A/G | -0.051327 | 0.009060 | -0.051904 | 0.017839 | 0.035117 | 0.016768 | -0.001449 | 0.010020 | 0.016345 | 0.019939 | -0.019240 | 0.018695 | 32.095 | Yes |
| rs798497 | 7 | 2795957 | G/A | -0.050050 | 0.008864 | -0.022422 | 0.017634 | -0.003661 | 0.016585 | -0.005065 | 0.009811 | 0.009048 | 0.019706 | 0.003268 | 0.018487 | 31.882 | Yes |
| rs520161 | 7 | 28210660 | C/T | -0.051040 | 0.009084 | 0.008804 | 0.018014 | -0.009387 | 0.016961 | -0.002235 | 0.010017 | -0.009699 | 0.020145 | 0.014202 | 0.018918 | 31.569 | Yes |
| rs42041 | 7 | 92246744 | G/C | 0.068559 | 0.009616 | -0.010878 | 0.018930 | 0.004470 | 0.017741 | 0.005290 | 0.010623 | 0.014869 | 0.021122 | -0.031922 | 0.019756 | 50.832 | Yes |
| rs12056672 | 8 | 57177012 | A/G | 0.055769 | 0.010036 | -0.027666 | 0.019981 | 0.011443 | 0.018384 | -0.015073 | 0.011140 | 0.021666 | 0.022377 | 0.010308 | 0.020538 | 30.879 | Yes |
| rs17212354 | 8 | 74097990 | C/T | -0.056936 | 0.012416 | 0.048250 | 0.024248 | 0.056857 | 0.022805 | 0.001838 | 0.013750 | -0.011276 | 0.027138 | 0.028878 | 0.025450 | 21.029 | No |
| rs6470764 | 8 | 130725665 | T/C | -0.053513 | 0.010193 | 0.007093 | 0.020210 | 0.000017 | 0.018917 | -0.009594 | 0.011265 | 0.050980 | 0.022588 | -0.040009 | 0.021124 | 27.562 | No |
| rs733254 | 8 | 135638632 | A/C | -0.046067 | 0.009118 | 0.014804 | 0.018248 | 0.024046 | 0.017110 | 0.002964 | 0.010076 | 0.001373 | 0.020353 | 0.000938 | 0.019060 | 25.526 | No |
| rs11144688 | 9 | 78542286 | A/G | -0.064769 | 0.012761 | 0.015153 | 0.024969 | 0.008357 | 0.023520 | -0.022164 | 0.014082 | 0.018966 | 0.027870 | 0.024715 | 0.026208 | 25.761 | No |
| rs2274692 | 9 | 98224360 | G/C | 0.050500 | 0.008903 | 0.012802 | 0.017848 | -0.029045 | 0.016300 | 0.025447 | 0.009897 | -0.028889 | 0.020000 | -0.003666 | 0.018216 | 32.174 | Yes |
| rs7856267 | 9 | 99131139 | C/T | 0.059198 | 0.010707 | -0.025504 | 0.020968 | 0.000653 | 0.019514 | 0.009298 | 0.011866 | 0.035309 | 0.023506 | -0.024682 | 0.021786 | 30.569 | Yes |
| rs12156470 | 9 | 119150166 | G/T | 0.048958 | 0.010494 | -0.072819 | 0.020528 | -0.007287 | 0.019177 | -0.000601 | 0.011653 | 0.007249 | 0.023045 | 0.003693 | 0.021430 | 21.765 | No |
| rs7466269 | 9 | 133464084 | G/A | -0.043940 | 0.008575 | -0.008515 | 0.017133 | 0.030863 | 0.016120 | -0.005856 | 0.009483 | -0.010917 | 0.019142 | 0.017376 | 0.017969 | 26.257 | No |
| rs7092536 | 10 | 81131332 | C/A | -0.043210 | 0.008685 | 0.026210 | 0.017191 | -0.004988 | 0.015697 | -0.005345 | 0.009643 | 0.007693 | 0.019231 | -0.001018 | 0.017512 | 24.753 | No |
| rs10883103 | 10 | 100220280 | G/A | -0.043356 | 0.008957 | 0.053694 | 0.017822 | 0.017831 | 0.016555 | -0.013219 | 0.009946 | 0.042302 | 0.019956 | -0.015885 | 0.018477 | 23.430 | No |
| rs7952436 | 11 | 67024534 | T/C | -0.136669 | 0.014889 | 0.015404 | 0.029136 | 0.036298 | 0.027368 | -0.018078 | 0.016459 | 0.025856 | 0.032636 | -0.008560 | 0.030571 | 84.258 | Yes |
| rs11049681 | 12 | 28661655 | G/A | -0.054792 | 0.008822 | 0.050591 | 0.017538 | -0.024439 | 0.016504 | 0.010319 | 0.009747 | -0.013922 | 0.019596 | 0.001519 | 0.018393 | 38.574 | Yes |
| rs7959830 | 12 | 66347368 | T/G | -0.065009 | 0.008671 | 0.012622 | 0.017417 | -0.001016 | 0.016030 | -0.005268 | 0.009637 | -0.016858 | 0.019494 | 0.012260 | 0.017874 | 56.209 | Yes |
| rs10748128 | 12 | 69827658 | T/G | 0.040045 | 0.008696 | 0.004144 | 0.017185 | -0.010979 | 0.016188 | 0.007880 | 0.009616 | -0.028416 | 0.019209 | 0.016328 | 0.018054 | 21.206 | No |

**Table S443:** Height → Educational attainment (74 SNPs, 30 at the stricter selection threshold) (continued)

| | | | | Exposure | | | | | | Outcome | | | | | | | |
|---|---|---|---|---|---|---|---|---|---|---|---|---|---|---|---|---|---|
| SNP | Chr | Position (bp) | EA/OA | $\hat{\gamma}_o$ | SE | $\hat{\gamma}_f$ | SE | $\hat{\gamma}_m$ | SE | $\hat{\beta}_o$ | SE | $\hat{\beta}_f$ | SE | $\hat{\beta}_m$ | SE | $F$ | Strict |
| rs2072593 | 12 | 93970026 | C/T | 0.056006 | 0.010114 | 0.004051 | 0.020202 | -0.018777 | 0.018881 | -0.017376 | 0.011174 | 0.059038 | 0.022580 | -0.025422 | 0.021060 | 30.664 | Yes |
| rs12829636 | 12 | 94639322 | G/A | 0.085904 | 0.018137 | -0.078389 | 0.035423 | -0.083420 | 0.033679 | 0.024819 | 0.020057 | -0.070446 | 0.039532 | 0.030604 | 0.037394 | 22.433 | No |
| rs10778161 | 12 | 102367384 | G/A | 0.045063 | 0.009394 | -0.016912 | 0.018761 | -0.019555 | 0.017279 | 0.001040 | 0.010437 | 0.013518 | 0.021076 | -0.015809 | 0.019339 | 23.011 | No |
| rs4942901 | 13 | 50548415 | T/C | 0.055032 | 0.009617 | -0.027043 | 0.019577 | 0.003686 | 0.017854 | 0.020112 | 0.010690 | -0.020543 | 0.021946 | 0.003769 | 0.019969 | 32.745 | Yes |
| rs2295164 | 14 | 92450384 | T/C | -0.047776 | 0.008496 | 0.041482 | 0.016798 | -0.001718 | 0.015497 | -0.004484 | 0.009459 | 0.006521 | 0.018858 | 0.001030 | 0.017320 | 31.622 | Yes |
| rs12592845 | 15 | 48684958 | T/C | -0.067784 | 0.014536 | 0.022943 | 0.028821 | 0.039249 | 0.026937 | -0.002884 | 0.016053 | -0.005107 | 0.032192 | 0.005420 | 0.029977 | 21.745 | No |
| rs35874463 | 15 | 67457698 | G/A | 0.080600 | 0.017213 | 0.001369 | 0.035040 | 0.012272 | 0.033075 | 0.007693 | 0.019021 | -0.006409 | 0.039015 | 0.000651 | 0.036732 | 21.926 | No |
| rs5742915 | 15 | 74336633 | C/T | 0.039501 | 0.008262 | -0.007920 | 0.016312 | -0.002092 | 0.015112 | -0.005119 | 0.009147 | 0.019777 | 0.018239 | -0.003451 | 0.016858 | 22.858 | No |
| rs4842838 | 15 | 84582124 | T/G | 0.056720 | 0.008263 | 0.015479 | 0.016357 | -0.026576 | 0.015346 | -0.011176 | 0.009138 | -0.006512 | 0.018299 | 0.030526 | 0.017135 | 47.119 | Yes |
| rs1516796 | 15 | 89353798 | A/C | 0.039288 | 0.008578 | -0.001272 | 0.016858 | -0.009328 | 0.015517 | -0.004505 | 0.009536 | -0.012081 | 0.018910 | 0.025201 | 0.017335 | 20.977 | No |
| rs28407189 | 15 | 89400680 | G/A | -0.138346 | 0.023735 | 0.047370 | 0.048157 | -0.080222 | 0.045666 | 0.048305 | 0.026368 | -0.142564 | 0.053825 | 0.056144 | 0.050870 | 33.975 | Yes |
| rs12148547 | 15 | 89446301 | A/G | -0.047538 | 0.009420 | 0.054422 | 0.018609 | -0.003463 | 0.017088 | -0.006002 | 0.010454 | 0.010435 | 0.020877 | -0.004584 | 0.019128 | 25.467 | No |
| rs2871865 | 15 | 99194896 | G/C | -0.075896 | 0.012901 | 0.012448 | 0.025747 | 0.012762 | 0.023822 | 0.000500 | 0.014270 | -0.002183 | 0.028648 | -0.012421 | 0.026497 | 34.609 | Yes |
| rs72755233 | 15 | 100692953 | A/G | -0.067792 | 0.012990 | 0.013854 | 0.025788 | -0.057035 | 0.024164 | -0.012775 | 0.014354 | -0.004426 | 0.028845 | 0.019963 | 0.026978 | 27.236 | No |
| rs78008686 | 16 | 71455088 | T/C | 0.096667 | 0.019265 | -0.143425 | 0.037455 | -0.004307 | 0.035298 | -0.006813 | 0.021291 | 0.006855 | 0.041860 | -0.013338 | 0.039367 | 25.178 | No |
| rs542939 | 17 | 27889986 | C/T | 0.046985 | 0.008690 | -0.024395 | 0.017121 | -0.006971 | 0.015956 | 0.009720 | 0.009601 | -0.013383 | 0.019146 | -0.008541 | 0.017801 | 29.233 | No |
| rs7405472 | 17 | 43222942 | C/G | -0.044347 | 0.009106 | 0.002892 | 0.018116 | 0.025140 | 0.016732 | 0.000248 | 0.010115 | 0.026360 | 0.020311 | -0.031337 | 0.018710 | 23.718 | No |
| rs9905385 | 17 | 59498250 | G/A | -0.063253 | 0.009021 | 0.017280 | 0.017817 | 0.008655 | 0.016324 | 0.009413 | 0.010033 | -0.008410 | 0.019964 | -0.013358 | 0.018220 | 49.165 | Yes |
| rs2854201 | 17 | 61947754 | A/G | 0.053546 | 0.009413 | -0.002523 | 0.018641 | -0.004038 | 0.017185 | 0.011312 | 0.010439 | -0.010518 | 0.020847 | 0.006587 | 0.019132 | 32.359 | Yes |
| rs35699973 | 18 | 20726731 | A/G | 0.059643 | 0.010361 | -0.014914 | 0.020965 | 0.038472 | 0.019123 | -0.003338 | 0.011481 | 0.007238 | 0.023423 | -0.009706 | 0.021347 | 33.137 | Yes |
| rs6054427 | 20 | 6635266 | A/G | -0.047730 | 0.008766 | 0.028634 | 0.017591 | -0.028130 | 0.016171 | -0.000026 | 0.009736 | 0.016360 | 0.019706 | -0.016213 | 0.018042 | 29.647 | No |
| rs143384 | 20 | 34025756 | G/A | 0.068549 | 0.008393 | 0.024968 | 0.016895 | 0.015584 | 0.015716 | 0.008541 | 0.009275 | -0.017083 | 0.018882 | 0.020338 | 0.017562 | 66.706 | Yes |
| rs3827339 | 22 | 33113688 | C/A | -0.052710 | 0.011359 | 0.030721 | 0.022258 | 0.022464 | 0.020529 | -0.011461 | 0.012614 | 0.019601 | 0.024928 | 0.014145 | 0.022926 | 21.533 | No |
| rs112004665 | 22 | 43637078 | T/C | -0.068016 | 0.013478 | 0.052076 | 0.026973 | 0.074933 | 0.024873 | -0.003690 | 0.014971 | 0.054191 | 0.030184 | -0.040701 | 0.027778 | 25.467 | No |

**Table S444:** Height → Ever smoked (74 SNPs, 30 at the stricter selection threshold)

| | | | | Exposure | | | | | | Outcome | | | | | | | |
|---|---|---|---|---|---|---|---|---|---|---|---|---|---|---|---|---|---|
| SNP | Chr | Position (bp) | EA/OA | $\hat{\gamma}_o$ | SE | $\hat{\gamma}_f$ | SE | $\hat{\gamma}_m$ | SE | $\hat{\beta}_o$ | SE | $\hat{\beta}_f$ | SE | $\hat{\beta}_m$ | SE | $F$ | Strict |
| rs721651 | 1 | 41563329 | C/A | -0.060690 | 0.010260 | 0.021075 | 0.020269 | 0.009006 | 0.018653 | -0.000414 | 0.006118 | -0.004710 | 0.012394 | 0.010562 | 0.011341 | 34.990 | Yes |
| rs945748 | 1 | 103483514 | T/C | -0.043491 | 0.008968 | 0.032649 | 0.017922 | 0.007728 | 0.016822 | 0.002713 | 0.005322 | 0.003147 | 0.010887 | -0.006118 | 0.010170 | 23.518 | No |
| rs61806196 | 1 | 119439951 | T/C | -0.108824 | 0.023418 | 0.122363 | 0.044189 | 0.012165 | 0.042512 | 0.002960 | 0.013855 | 0.008521 | 0.026822 | -0.022663 | 0.025710 | 21.595 | No |
| rs60077625 | 1 | 172098794 | A/G | 0.042251 | 0.009131 | 0.001804 | 0.017959 | -0.006785 | 0.016514 | 0.000507 | 0.005495 | 0.002537 | 0.011015 | -0.007430 | 0.010027 | 21.411 | No |
| rs12048049 | 1 | 218597297 | G/C | 0.048280 | 0.009447 | 0.001287 | 0.018748 | -0.017350 | 0.017264 | 0.013141 | 0.005660 | -0.005821 | 0.011464 | -0.021538 | 0.010497 | 26.118 | No |
| rs6720580 | 2 | 25270433 | C/T | 0.048594 | 0.008610 | -0.012745 | 0.017340 | -0.013117 | 0.015801 | -0.011684 | 0.005190 | 0.013471 | 0.010562 | 0.003015 | 0.009568 | 31.854 | Yes |
| rs3791679 | 2 | 56096892 | G/A | -0.072348 | 0.009832 | 0.016294 | 0.019742 | -0.021444 | 0.018310 | -0.007347 | 0.005812 | 0.009663 | 0.011972 | 0.001470 | 0.011070 | 54.146 | Yes |
| rs114707893 | 2 | 97566051 | T/C | -0.136710 | 0.026858 | 0.077278 | 0.052821 | 0.043739 | 0.049385 | -0.023237 | 0.015805 | 0.001535 | 0.031827 | 0.044279 | 0.029580 | 25.909 | No |
| rs921968 | 2 | 219272294 | T/G | 0.041795 | 0.008377 | -0.035530 | 0.016719 | 0.006683 | 0.015546 | 0.001534 | 0.004954 | 0.002173 | 0.010140 | -0.004855 | 0.009394 | 24.893 | No |
| rs55733211 | 2 | 220177603 | A/G | -0.156139 | 0.029340 | 0.085349 | 0.058089 | 0.045943 | 0.054644 | 0.022133 | 0.017403 | 0.002823 | 0.035452 | -0.048462 | 0.033133 | 28.321 | No |
| rs34855814 | 2 | 239795107 | T/C | -0.039908 | 0.008320 | 0.040431 | 0.016253 | 0.024668 | 0.015312 | -0.000858 | 0.004932 | -0.002396 | 0.009893 | 0.004508 | 0.009271 | 23.008 | No |
| rs2012641 | 3 | 37945154 | T/C | 0.054520 | 0.011421 | -0.023254 | 0.022455 | -0.060421 | 0.020938 | -0.005669 | 0.006809 | -0.001940 | 0.013709 | 0.012691 | 0.012671 | 22.788 | No |
| rs2564923 | 3 | 53103262 | G/A | -0.042782 | 0.008706 | 0.009493 | 0.017220 | 0.007710 | 0.015770 | -0.006202 | 0.005223 | 0.015656 | 0.010544 | 0.002486 | 0.009585 | 24.148 | No |
| rs6764764 | 3 | 134331167 | T/C | -0.041979 | 0.008785 | 0.006804 | 0.017523 | 0.036372 | 0.016148 | 0.005091 | 0.005277 | -0.003984 | 0.010726 | -0.003019 | 0.009800 | 22.834 | No |
| rs1344672 | 3 | 141125705 | G/C | 0.059563 | 0.008262 | 0.014313 | 0.016500 | 0.033567 | 0.015636 | 0.005946 | 0.004883 | -0.026503 | 0.010026 | 0.014329 | 0.009440 | 51.974 | Yes |
| rs764129 | 3 | 185547917 | T/C | 0.045099 | 0.008705 | -0.031237 | 0.017467 | -0.001044 | 0.015884 | 0.002322 | 0.005255 | -0.001752 | 0.010680 | -0.002309 | 0.009652 | 26.841 | No |
| rs13103931 | 4 | 17892400 | G/T | -0.073771 | 0.012267 | -0.018240 | 0.024278 | -0.002452 | 0.022291 | -0.009526 | 0.007311 | 0.017381 | 0.014724 | 0.002911 | 0.013497 | 36.166 | Yes |
| rs17720753 | 4 | 145578667 | C/T | 0.053938 | 0.008346 | -0.001731 | 0.016435 | 0.000215 | 0.015435 | -0.001907 | 0.004926 | 0.014498 | 0.010005 | -0.012188 | 0.009350 | 41.767 | Yes |
| rs35568075 | 4 | 172998242 | G/A | -0.040303 | 0.008647 | 0.017321 | 0.017268 | 0.055976 | 0.015902 | -0.004847 | 0.005204 | 0.031921 | 0.010570 | -0.015694 | 0.009666 | 21.724 | No |
| rs3846512 | 5 | 55022038 | C/T | -0.045433 | 0.008757 | 0.016547 | 0.017284 | 0.009777 | 0.015852 | -0.000614 | 0.005266 | 0.020850 | 0.010576 | -0.017031 | 0.009638 | 26.917 | No |
| rs4916664 | 5 | 88306561 | T/C | -0.043319 | 0.008566 | 0.013542 | 0.016923 | 0.014648 | 0.015502 | 0.010633 | 0.005148 | -0.031475 | 0.010359 | 0.006194 | 0.009416 | 25.574 | No |
| rs74528835 | 5 | 122028219 | G/A | -0.097937 | 0.021368 | 0.043307 | 0.042596 | 0.118188 | 0.041032 | 0.009758 | 0.012634 | -0.015407 | 0.026092 | 0.001265 | 0.024864 | 21.007 | No |
| rs56083751 | 5 | 131664638 | A/T | 0.039877 | 0.008583 | -0.001561 | 0.016903 | -0.003583 | 0.015535 | -0.003277 | 0.005157 | 0.016552 | 0.010347 | -0.009282 | 0.009414 | 21.586 | No |
| rs888678 | 5 | 134409321 | A/G | -0.039791 | 0.008438 | 0.025467 | 0.016690 | 0.008320 | 0.015667 | 0.008773 | 0.004980 | 0.006825 | 0.010147 | -0.019912 | 0.009481 | 22.238 | No |
| rs12198986 | 6 | 7720059 | A/G | 0.050642 | 0.008236 | -0.015788 | 0.016384 | 0.010015 | 0.015301 | 0.005354 | 0.004866 | -0.014732 | 0.009936 | 0.007427 | 0.009245 | 37.808 | Yes |

**Table S444:** Height $\rightarrow$ Ever smoked (74 SNPs, 30 at the stricter selection threshold) (continued)

| | | | | Exposure | | | | | | Outcome | | | | | | | |
|---|---|---|---|---|---|---|---|---|---|---|---|---|---|---|---|---|---|
| SNP | Chr | Position (bp) | EA/OA | $\hat{\gamma}_o$ | SE | $\hat{\gamma}_f$ | SE | $\hat{\gamma}_m$ | SE | $\hat{\beta}_o$ | SE | $\hat{\beta}_f$ | SE | $\hat{\beta}_m$ | SE | $F$ | Strict |
| rs41271299 | 6 | 19839415 | T/C | 0.118654 | 0.018661 | 0.001657 | 0.036630 | 0.023292 | 0.034846 | 0.013889 | 0.011020 | 0.003568 | 0.022295 | -0.028988 | 0.021021 | 40.429 | Yes |
| rs7766641 | 6 | 26184102 | A/G | -0.060900 | 0.009435 | -0.030328 | 0.018715 | 0.025731 | 0.017390 | -0.009227 | 0.005580 | -0.000509 | 0.011354 | 0.013319 | 0.010545 | 41.663 | Yes |
| rs2736171 | 6 | 31595487 | G/A | -0.044327 | 0.008623 | 0.034145 | 0.017312 | -0.026108 | 0.016122 | 0.002452 | 0.005125 | -0.009275 | 0.010560 | 0.003286 | 0.009788 | 26.425 | No |
| rs34942621 | 6 | 33646861 | T/C | -0.064512 | 0.012255 | 0.038371 | 0.024579 | 0.055010 | 0.022921 | 0.000435 | 0.007233 | -0.017145 | 0.014946 | 0.018956 | 0.013875 | 27.711 | No |
| rs2797964 | 6 | 34185755 | T/C | -0.092294 | 0.014724 | 0.031515 | 0.029688 | -0.030223 | 0.027123 | 0.001021 | 0.008729 | -0.034836 | 0.017969 | 0.016695 | 0.016354 | 39.291 | Yes |
| rs9401883 | 6 | 126797111 | G/A | 0.040676 | 0.008526 | -0.012483 | 0.017064 | 0.030332 | 0.015634 | -0.002855 | 0.005130 | -0.017263 | 0.010478 | 0.017486 | 0.009543 | 22.761 | No |
| rs6570507 | 6 | 142679572 | A/G | -0.051327 | 0.009060 | -0.051904 | 0.017839 | 0.035117 | 0.016768 | -0.000815 | 0.005357 | -0.002289 | 0.010858 | 0.006078 | 0.010154 | 32.095 | Yes |
| rs798497 | 7 | 2795957 | G/A | -0.050050 | 0.008864 | -0.022422 | 0.017634 | -0.003661 | 0.016585 | -0.000296 | 0.005263 | -0.003404 | 0.010718 | 0.001153 | 0.010028 | 31.882 | Yes |
| rs520161 | 7 | 28210660 | C/T | -0.051040 | 0.009084 | 0.008804 | 0.018014 | -0.009387 | 0.016961 | 0.000826 | 0.005362 | -0.009043 | 0.010962 | 0.000915 | 0.010257 | 31.569 | Yes |
| rs42041 | 7 | 92246744 | G/C | 0.068559 | 0.009616 | -0.010878 | 0.018930 | 0.004470 | 0.017741 | 0.000720 | 0.005678 | 0.003130 | 0.011468 | -0.001491 | 0.010698 | 50.832 | Yes |
| rs12056672 | 8 | 57177012 | A/G | 0.055769 | 0.010036 | -0.027666 | 0.019981 | 0.011443 | 0.018384 | -0.002750 | 0.006008 | 0.005097 | 0.012201 | 0.002398 | 0.011166 | 30.879 | Yes |
| rs17212354 | 8 | 74097990 | C/T | -0.056936 | 0.012416 | 0.048250 | 0.024248 | 0.056857 | 0.022805 | -0.009142 | 0.007385 | 0.008464 | 0.014782 | 0.002652 | 0.013831 | 21.029 | No |
| rs6470764 | 8 | 130725665 | T/C | -0.053513 | 0.010193 | 0.007093 | 0.020210 | 0.000017 | 0.018917 | -0.000891 | 0.006030 | 0.001360 | 0.012268 | -0.001023 | 0.011443 | 27.562 | No |
| rs733254 | 8 | 135638632 | A/C | -0.046067 | 0.009118 | 0.014804 | 0.018248 | 0.024046 | 0.017110 | -0.007492 | 0.005393 | -0.000650 | 0.011052 | 0.015968 | 0.010333 | 25.526 | No |
| rs11144688 | 9 | 78542286 | A/G | -0.064769 | 0.012761 | 0.015153 | 0.024969 | 0.008357 | 0.023520 | -0.012281 | 0.007518 | 0.013959 | 0.015132 | 0.009567 | 0.014194 | 25.761 | No |
| rs2274692 | 9 | 98224360 | G/C | 0.050500 | 0.008903 | 0.012802 | 0.017848 | -0.029045 | 0.016300 | -0.006666 | 0.005349 | 0.010102 | 0.010911 | 0.006973 | 0.009910 | 32.174 | Yes |
| rs7856267 | 9 | 99131139 | C/T | 0.059198 | 0.010707 | -0.025504 | 0.020968 | 0.000653 | 0.019514 | 0.000622 | 0.006391 | -0.006365 | 0.012814 | 0.002286 | 0.011825 | 30.569 | Yes |
| rs12156470 | 9 | 119150166 | G/T | 0.048958 | 0.010494 | -0.072819 | 0.020528 | -0.007287 | 0.019177 | -0.001499 | 0.006293 | -0.005319 | 0.012575 | 0.007351 | 0.011640 | 21.765 | No |
| rs7466269 | 9 | 133464084 | G/A | -0.043940 | 0.008575 | -0.008515 | 0.017133 | 0.030863 | 0.016120 | 0.002810 | 0.005074 | 0.011081 | 0.010402 | -0.015772 | 0.009732 | 26.257 | No |
| rs7092536 | 10 | 81131332 | C/A | -0.043210 | 0.008685 | 0.026210 | 0.017191 | -0.004988 | 0.015697 | 0.004122 | 0.005206 | 0.003588 | 0.010492 | -0.013163 | 0.009514 | 24.753 | No |
| rs10883103 | 10 | 100220280 | G/A | -0.043356 | 0.008957 | 0.053694 | 0.017822 | 0.017831 | 0.016555 | 0.003196 | 0.005376 | -0.008174 | 0.010910 | 0.000262 | 0.010040 | 23.430 | No |
| rs7952436 | 11 | 67024534 | T/C | -0.136669 | 0.014889 | 0.015404 | 0.029136 | 0.036298 | 0.027368 | 0.001155 | 0.008809 | 0.008922 | 0.017744 | -0.008538 | 0.016573 | 84.258 | Yes |
| rs11049681 | 12 | 28661655 | G/A | -0.054792 | 0.008822 | 0.050591 | 0.017538 | -0.024439 | 0.016504 | -0.007833 | 0.005212 | 0.021672 | 0.010650 | -0.004268 | 0.009977 | 38.574 | Yes |
| rs7959830 | 12 | 66347368 | T/G | -0.065009 | 0.008671 | 0.012622 | 0.017417 | -0.001016 | 0.016030 | -0.000986 | 0.005208 | 0.004652 | 0.010624 | -0.001723 | 0.009706 | 56.209 | Yes |
| rs10748128 | 12 | 69827658 | T/G | 0.040045 | 0.008696 | 0.004144 | 0.017185 | -0.010979 | 0.016188 | -0.003838 | 0.005141 | 0.016221 | 0.010463 | -0.008697 | 0.009808 | 21.206 | No |

**Table S444:** Height $\rightarrow$ Ever smoked (74 SNPs, 30 at the stricter selection threshold) (continued)

| | | | | Exposure | | | | | | Outcome | | | | | | | |
|---|---|---|---|---|---|---|---|---|---|---|---|---|---|---|---|---|---|
| SNP | Chr | Position (bp) | EA/OA | $\hat{\gamma}_o$ | SE | $\hat{\gamma}_f$ | SE | $\hat{\gamma}_m$ | SE | $\hat{\beta}_o$ | SE | $\hat{\beta}_f$ | SE | $\hat{\beta}_m$ | SE | $F$ | Strict |
| rs2072593 | 12 | 93970026 | C/T | 0.056006 | 0.010114 | 0.004051 | 0.020202 | -0.018777 | 0.018881 | 0.001105 | 0.005983 | 0.001054 | 0.012249 | -0.005334 | 0.011414 | 30.664 | Yes |
| rs12829636 | 12 | 94639322 | G/A | 0.085904 | 0.018137 | -0.078389 | 0.035423 | -0.083420 | 0.033679 | -0.002755 | 0.010758 | -0.001660 | 0.021545 | 0.010048 | 0.020332 | 22.433 | No |
| rs10778161 | 12 | 102367384 | G/A | 0.045063 | 0.009394 | -0.016912 | 0.018761 | -0.019555 | 0.017279 | 0.006478 | 0.005647 | 0.002723 | 0.011508 | -0.013537 | 0.010513 | 23.011 | No |
| rs4942901 | 13 | 50548415 | T/C | 0.055032 | 0.009617 | -0.027043 | 0.019577 | 0.003686 | 0.017854 | -0.000753 | 0.005768 | 0.011666 | 0.011986 | -0.009551 | 0.010884 | 32.745 | Yes |
| rs2295164 | 14 | 92450384 | T/C | -0.047776 | 0.008496 | 0.041482 | 0.016798 | -0.001718 | 0.015497 | -0.008688 | 0.005126 | 0.005974 | 0.010325 | 0.008049 | 0.009425 | 31.622 | Yes |
| rs12592845 | 15 | 48684958 | T/C | -0.067784 | 0.014536 | 0.022943 | 0.028821 | 0.039249 | 0.026937 | -0.004769 | 0.008598 | 0.010822 | 0.017477 | -0.004490 | 0.016252 | 21.745 | No |
| rs35874463 | 15 | 67457698 | G/A | 0.080600 | 0.017213 | 0.001369 | 0.035040 | 0.012272 | 0.033075 | -0.000919 | 0.010170 | 0.013714 | 0.021194 | -0.014161 | 0.019913 | 21.926 | No |
| rs5742915 | 15 | 74336633 | C/T | 0.039501 | 0.008262 | -0.007920 | 0.016312 | -0.002092 | 0.015112 | 0.002933 | 0.004899 | -0.004334 | 0.009902 | 0.003698 | 0.009151 | 22.858 | No |
| rs4842838 | 15 | 84582124 | T/G | 0.056720 | 0.008263 | 0.015479 | 0.016357 | -0.026576 | 0.015346 | -0.000866 | 0.004888 | 0.010529 | 0.009942 | -0.008494 | 0.009294 | 47.119 | Yes |
| rs1516796 | 15 | 89353798 | A/C | 0.039288 | 0.008578 | -0.001272 | 0.016858 | -0.009328 | 0.015517 | -0.008379 | 0.005153 | 0.009574 | 0.010333 | 0.009366 | 0.009442 | 20.977 | No |
| rs28407189 | 15 | 89400680 | G/A | -0.138346 | 0.023735 | 0.047370 | 0.048157 | -0.080222 | 0.045666 | 0.000307 | 0.014028 | 0.016716 | 0.029274 | -0.011149 | 0.027560 | 33.975 | Yes |
| rs12148547 | 15 | 89446301 | A/G | -0.047538 | 0.009420 | 0.054422 | 0.018609 | -0.003463 | 0.017088 | 0.006173 | 0.005634 | 0.005005 | 0.011380 | -0.015532 | 0.010388 | 25.467 | No |
| rs2871865 | 15 | 99194896 | G/C | -0.075896 | 0.012901 | 0.012448 | 0.025747 | 0.012762 | 0.023822 | -0.001235 | 0.007638 | -0.000590 | 0.015568 | 0.008696 | 0.014388 | 34.609 | Yes |
| rs72755233 | 15 | 100692953 | A/G | -0.067792 | 0.012990 | 0.013854 | 0.025788 | -0.057035 | 0.024164 | 0.008582 | 0.007679 | -0.038568 | 0.015668 | 0.019728 | 0.014646 | 27.236 | No |
| rs78008686 | 16 | 71455088 | T/C | 0.096667 | 0.019265 | -0.143425 | 0.037455 | -0.004307 | 0.035298 | 0.010859 | 0.011414 | -0.056219 | 0.022731 | 0.029765 | 0.021305 | 25.178 | No |
| rs542939 | 17 | 27889986 | C/T | 0.046985 | 0.008690 | -0.024395 | 0.017121 | -0.006971 | 0.015956 | -0.005200 | 0.005139 | -0.003013 | 0.010427 | 0.011445 | 0.009660 | 29.233 | No |
| rs7405472 | 17 | 43222942 | C/G | -0.044347 | 0.009106 | 0.002892 | 0.018116 | 0.025140 | 0.016732 | 0.004107 | 0.005465 | 0.001973 | 0.011067 | -0.006362 | 0.010149 | 23.718 | No |
| rs9905385 | 17 | 59498250 | G/A | -0.063253 | 0.009021 | 0.017280 | 0.017817 | 0.008655 | 0.016324 | -0.008039 | 0.005415 | 0.011067 | 0.010900 | 0.004419 | 0.009922 | 49.165 | Yes |
| rs2854201 | 17 | 61947754 | A/G | 0.053546 | 0.009413 | -0.002523 | 0.018641 | -0.004038 | 0.017185 | -0.003570 | 0.005634 | -0.009081 | 0.011356 | 0.011766 | 0.010386 | 32.359 | Yes |
| rs35699973 | 18 | 20726731 | A/G | 0.059643 | 0.010361 | -0.014914 | 0.020965 | 0.038472 | 0.019123 | -0.002432 | 0.006175 | -0.005698 | 0.012732 | 0.008778 | 0.011578 | 33.137 | Yes |
| rs6054427 | 20 | 6635266 | A/G | -0.047730 | 0.008766 | 0.028634 | 0.017591 | -0.028130 | 0.016171 | 0.000796 | 0.005277 | 0.015026 | 0.010776 | -0.015742 | 0.009826 | 29.647 | No |
| rs143384 | 20 | 34025756 | G/A | 0.068549 | 0.008393 | 0.024968 | 0.016895 | 0.015584 | 0.015716 | 0.003150 | 0.004962 | -0.004155 | 0.010248 | -0.007625 | 0.009514 | 66.706 | Yes |
| rs3827339 | 22 | 33113688 | C/A | -0.052710 | 0.011359 | 0.030721 | 0.022258 | 0.022464 | 0.020529 | -0.004731 | 0.006790 | -0.011269 | 0.013613 | 0.018177 | 0.012485 | 21.533 | No |
| rs112004665 | 22 | 43637078 | T/C | -0.068016 | 0.013478 | 0.052076 | 0.026973 | 0.074933 | 0.024873 | 0.008321 | 0.008043 | -0.012368 | 0.016395 | -0.008258 | 0.015089 | 25.467 | No |

**Table S445:** Height → Ever used cannabis (74 SNPs, 30 at the stricter selection threshold)

| | | | | Exposure | | | | | | Outcome | | | | | | | |
|---|---|---|---|---|---|---|---|---|---|---|---|---|---|---|---|---|---|
| SNP | Chr | Position (bp) | EA/OA | $\hat{\gamma}_o$ | SE | $\hat{\gamma}_f$ | SE | $\hat{\gamma}_m$ | SE | $\hat{\beta}_o$ | SE | $\hat{\beta}_f$ | SE | $\hat{\beta}_m$ | SE | $F$ | Strict |
| rs721651 | 1 | 41563329 | C/A | -0.060690 | 0.010260 | 0.021075 | 0.020269 | 0.009006 | 0.018653 | -0.004572 | 0.008537 | 0.015482 | 0.017837 | -0.004731 | 0.016180 | 34.990 | Yes |
| rs945748 | 1 | 103483514 | T/C | -0.043491 | 0.008968 | 0.032649 | 0.017922 | 0.007728 | 0.016822 | -0.005239 | 0.007422 | -0.026624 | 0.015139 | 0.035413 | 0.014206 | 23.518 | No |
| rs61806196 | 1 | 119439951 | T/C | -0.108824 | 0.023418 | 0.122363 | 0.044189 | 0.012165 | 0.042512 | -0.001705 | 0.018792 | 0.049984 | 0.035574 | -0.065891 | 0.033819 | 21.595 | No |
| rs60077625 | 1 | 172098794 | A/G | 0.042251 | 0.009131 | 0.001804 | 0.017959 | -0.006785 | 0.016514 | 0.011625 | 0.007812 | -0.008537 | 0.015335 | -0.022587 | 0.014038 | 21.411 | No |
| rs12048049 | 1 | 218597297 | G/C | 0.048280 | 0.009447 | 0.001287 | 0.018748 | -0.017350 | 0.017264 | 0.000832 | 0.007924 | 0.017804 | 0.015928 | -0.021676 | 0.014548 | 26.118 | No |
| rs6720580 | 2 | 25270433 | C/T | 0.048594 | 0.008610 | -0.012745 | 0.017340 | -0.013117 | 0.015801 | 0.003916 | 0.007297 | 0.011339 | 0.014574 | -0.015827 | 0.013263 | 31.854 | Yes |
| rs3791679 | 2 | 56096892 | G/A | -0.072348 | 0.009832 | 0.016294 | 0.019742 | -0.021444 | 0.018310 | -0.004312 | 0.008097 | 0.019756 | 0.016444 | -0.015515 | 0.015382 | 54.146 | Yes |
| rs114707893 | 2 | 97566051 | T/C | -0.136710 | 0.026858 | 0.077278 | 0.052821 | 0.043739 | 0.049385 | -0.037848 | 0.022511 | 0.045948 | 0.042428 | 0.012275 | 0.039888 | 25.909 | No |
| rs921968 | 2 | 219272294 | T/G | 0.041795 | 0.008377 | -0.035530 | 0.016719 | 0.006683 | 0.015546 | -0.000934 | 0.006927 | -0.005342 | 0.014193 | 0.011825 | 0.012981 | 24.893 | No |
| rs55733211 | 2 | 220177603 | A/G | -0.156139 | 0.029340 | 0.085349 | 0.058089 | 0.045943 | 0.054644 | 0.013177 | 0.024962 | 0.041059 | 0.050380 | -0.070432 | 0.048071 | 28.321 | No |
| rs34855814 | 2 | 239795107 | T/C | -0.039908 | 0.008320 | 0.040431 | 0.016253 | 0.024668 | 0.015312 | 0.009983 | 0.006930 | 0.010031 | 0.013832 | -0.028668 | 0.012959 | 23.008 | No |
| rs2012641 | 3 | 37945154 | T/C | 0.054520 | 0.011421 | -0.023254 | 0.022455 | -0.060421 | 0.020938 | -0.002359 | 0.009488 | -0.018708 | 0.018535 | 0.023828 | 0.017244 | 22.788 | No |
| rs2564923 | 3 | 53103262 | G/A | -0.042782 | 0.008706 | 0.009493 | 0.017220 | 0.007710 | 0.015770 | 0.002863 | 0.007323 | 0.019598 | 0.014530 | -0.025066 | 0.013276 | 24.148 | No |
| rs6764764 | 3 | 134331167 | T/C | -0.041979 | 0.008785 | 0.006804 | 0.017523 | 0.036372 | 0.016148 | -0.001250 | 0.007356 | -0.010455 | 0.014696 | 0.012790 | 0.013569 | 22.834 | No |
| rs1344672 | 3 | 141125705 | G/C | 0.059563 | 0.008262 | 0.014313 | 0.016500 | 0.033567 | 0.015636 | 0.006417 | 0.006773 | -0.018429 | 0.013794 | 0.011294 | 0.013062 | 51.974 | Yes |
| rs764129 | 3 | 185547917 | T/C | 0.045099 | 0.008705 | -0.031237 | 0.017467 | -0.001044 | 0.015884 | -0.000014 | 0.007376 | -0.008631 | 0.014787 | 0.008758 | 0.013457 | 26.841 | No |
| rs13103931 | 4 | 17892400 | G/T | -0.073771 | 0.012267 | -0.018240 | 0.024278 | -0.002452 | 0.022291 | -0.005790 | 0.010301 | 0.003371 | 0.020431 | 0.000039 | 0.018482 | 36.166 | Yes |
| rs17720753 | 4 | 145578667 | C/T | 0.053938 | 0.008346 | -0.001731 | 0.016435 | 0.000215 | 0.015435 | 0.005822 | 0.006829 | 0.014182 | 0.013930 | -0.024445 | 0.013101 | 41.767 | Yes |
| rs35568075 | 4 | 172998242 | G/A | -0.040303 | 0.008647 | 0.017321 | 0.017268 | 0.055976 | 0.015902 | -0.003134 | 0.007225 | 0.033872 | 0.014702 | -0.034331 | 0.013545 | 21.724 | No |
| rs3846512 | 5 | 55022038 | C/T | -0.045433 | 0.008757 | 0.016547 | 0.017284 | 0.009777 | 0.015852 | -0.001421 | 0.007331 | 0.020860 | 0.014472 | -0.022010 | 0.013391 | 26.917 | No |
| rs4916664 | 5 | 88306561 | T/C | -0.043319 | 0.008566 | 0.013542 | 0.016923 | 0.014648 | 0.015502 | -0.008540 | 0.007176 | 0.000559 | 0.014592 | 0.018360 | 0.013280 | 25.574 | No |
| rs74528835 | 5 | 122028219 | G/A | -0.097937 | 0.021368 | 0.043307 | 0.042596 | 0.118188 | 0.041032 | -0.001600 | 0.017585 | -0.029853 | 0.035358 | 0.049134 | 0.034460 | 21.007 | No |
| rs56083751 | 5 | 131664638 | A/T | 0.039877 | 0.008583 | -0.001561 | 0.016903 | -0.003583 | 0.015535 | -0.006984 | 0.007238 | 0.010640 | 0.014255 | 0.001978 | 0.012899 | 21.586 | No |
| rs888678 | 5 | 134409321 | A/G | -0.039791 | 0.008438 | 0.025467 | 0.016690 | 0.008320 | 0.015667 | 0.003963 | 0.006962 | 0.009590 | 0.014038 | -0.014395 | 0.013267 | 22.238 | No |
| rs12198986 | 6 | 7720059 | A/G | 0.050642 | 0.008236 | -0.015788 | 0.016384 | 0.010015 | 0.015301 | 0.005796 | 0.006797 | -0.001791 | 0.013677 | -0.006328 | 0.012712 | 37.808 | Yes |

**Table S445:** Height → Ever used cannabis (74 SNPs, 30 at the stricter selection threshold) (continued)

| | | | | Exposure | | | | | | Outcome | | | | | | | |
|---|---|---|---|---|---|---|---|---|---|---|---|---|---|---|---|---|---|
| SNP | Chr | Position (bp) | EA/OA | $\hat{\gamma}_o$ | SE | $\hat{\gamma}_f$ | SE | $\hat{\gamma}_m$ | SE | $\hat{\beta}_o$ | SE | $\hat{\beta}_f$ | SE | $\hat{\beta}_m$ | SE | $F$ | Strict |
| rs41271299 | 6 | 19839415 | T/C | 0.118654 | 0.018661 | 0.001657 | 0.036630 | 0.023292 | 0.034846 | -0.007639 | 0.015374 | 0.048528 | 0.030142 | -0.034535 | 0.028388 | 40.429 | Yes |
| rs7766641 | 6 | 26184102 | A/G | -0.060900 | 0.009435 | -0.030328 | 0.018715 | 0.025731 | 0.017390 | 0.003315 | 0.007710 | 0.015047 | 0.015522 | -0.009371 | 0.014300 | 41.663 | Yes |
| rs2736171 | 6 | 31595487 | G/A | -0.044327 | 0.008623 | 0.034145 | 0.017312 | -0.026108 | 0.016122 | -0.002235 | 0.007116 | 0.014153 | 0.014696 | -0.006466 | 0.013677 | 26.425 | No |
| rs34942621 | 6 | 33646861 | T/C | -0.064512 | 0.012255 | 0.038371 | 0.024579 | 0.055010 | 0.022921 | -0.001589 | 0.009942 | -0.011063 | 0.020747 | 0.013507 | 0.019375 | 27.711 | No |
| rs2797964 | 6 | 34185755 | T/C | -0.092294 | 0.014724 | 0.031515 | 0.029688 | -0.030223 | 0.027123 | -0.000882 | 0.012153 | 0.023263 | 0.025102 | -0.029029 | 0.022927 | 39.291 | Yes |
| rs9401883 | 6 | 126797111 | G/A | 0.040676 | 0.008526 | -0.012483 | 0.017064 | 0.030332 | 0.015634 | -0.009092 | 0.007203 | -0.001480 | 0.014677 | 0.023760 | 0.013342 | 22.761 | No |
| rs6570507 | 6 | 142679572 | A/G | -0.051327 | 0.009060 | -0.051904 | 0.017839 | 0.035117 | 0.016768 | -0.016876 | 0.007489 | 0.026915 | 0.015110 | 0.004021 | 0.014109 | 32.095 | Yes |
| rs798497 | 7 | 2795957 | G/A | -0.050050 | 0.008864 | -0.022422 | 0.017634 | -0.003661 | 0.016585 | -0.000834 | 0.007421 | 0.006605 | 0.014908 | -0.008160 | 0.014084 | 31.882 | Yes |
| rs520161 | 7 | 28210660 | C/T | -0.051040 | 0.009084 | 0.008804 | 0.018014 | -0.009387 | 0.016961 | -0.008959 | 0.007511 | -0.007525 | 0.015365 | 0.023007 | 0.014668 | 31.569 | Yes |
| rs42041 | 7 | 92246744 | G/C | 0.068559 | 0.009616 | -0.010878 | 0.018930 | 0.004470 | 0.017741 | -0.006335 | 0.007936 | -0.016792 | 0.016036 | 0.031563 | 0.015019 | 50.832 | Yes |
| rs12056672 | 8 | 57177012 | A/G | 0.055769 | 0.010036 | -0.027666 | 0.019981 | 0.011443 | 0.018384 | 0.009107 | 0.008385 | -0.015361 | 0.016804 | 0.003126 | 0.015463 | 30.879 | Yes |
| rs17212354 | 8 | 74097990 | C/T | -0.056936 | 0.012416 | 0.048250 | 0.024248 | 0.056857 | 0.022805 | -0.008916 | 0.010297 | -0.016597 | 0.020446 | 0.030049 | 0.019514 | 21.029 | No |
| rs6470764 | 8 | 130725665 | T/C | -0.053513 | 0.010193 | 0.007093 | 0.020210 | 0.000017 | 0.018917 | -0.002639 | 0.008423 | -0.001183 | 0.017180 | -0.004460 | 0.016029 | 27.562 | No |
| rs733254 | 8 | 135638632 | A/C | -0.046067 | 0.009118 | 0.014804 | 0.018248 | 0.024046 | 0.017110 | -0.002205 | 0.007625 | -0.002298 | 0.015464 | 0.010534 | 0.014490 | 25.526 | No |
| rs11144688 | 9 | 78542286 | A/G | -0.064769 | 0.012761 | 0.015153 | 0.024969 | 0.008357 | 0.023520 | -0.018555 | 0.010406 | 0.023125 | 0.020900 | 0.009963 | 0.019495 | 25.761 | No |
| rs2274692 | 9 | 98224360 | G/C | 0.050500 | 0.008903 | 0.012802 | 0.017848 | -0.029045 | 0.016300 | 0.008383 | 0.007556 | -0.029438 | 0.015234 | 0.017051 | 0.013808 | 32.174 | Yes |
| rs7856267 | 9 | 99131139 | C/T | 0.059198 | 0.010707 | -0.025504 | 0.020968 | 0.000653 | 0.019514 | -0.001087 | 0.008941 | -0.011916 | 0.018035 | 0.018573 | 0.016598 | 30.569 | Yes |
| rs12156470 | 9 | 119150166 | G/T | 0.048958 | 0.010494 | -0.072819 | 0.020528 | -0.007287 | 0.019177 | -0.002693 | 0.008875 | 0.029401 | 0.017514 | -0.029262 | 0.016132 | 21.765 | No |
| rs7466269 | 9 | 133464084 | G/A | -0.043940 | 0.008575 | -0.008515 | 0.017133 | 0.030863 | 0.016120 | -0.000742 | 0.007086 | 0.001297 | 0.014533 | -0.007641 | 0.013705 | 26.257 | No |
| rs7092536 | 10 | 81131332 | C/A | -0.043210 | 0.008685 | 0.026210 | 0.017191 | -0.004988 | 0.015697 | 0.003991 | 0.007281 | -0.012381 | 0.014298 | 0.005408 | 0.013064 | 24.753 | No |
| rs10883103 | 10 | 100220280 | G/A | -0.043356 | 0.008957 | 0.053694 | 0.017822 | 0.017831 | 0.016555 | 0.001136 | 0.007549 | -0.015997 | 0.015364 | 0.014014 | 0.014141 | 23.430 | No |
| rs7952436 | 11 | 67024534 | T/C | -0.136669 | 0.014889 | 0.015404 | 0.029136 | 0.036298 | 0.027368 | 0.001172 | 0.012390 | -0.018034 | 0.024777 | 0.008949 | 0.023288 | 84.258 | Yes |
| rs11049681 | 12 | 28661655 | G/A | -0.054792 | 0.008822 | 0.050591 | 0.017538 | -0.024439 | 0.016504 | -0.003052 | 0.007319 | 0.028337 | 0.014948 | -0.017707 | 0.013920 | 38.574 | Yes |
| rs7959830 | 12 | 66347368 | T/G | -0.065009 | 0.008671 | 0.012622 | 0.017417 | -0.001016 | 0.016030 | -0.014625 | 0.007314 | 0.008415 | 0.014591 | 0.012419 | 0.013313 | 56.209 | Yes |
| rs10748128 | 12 | 69827658 | T/G | 0.040045 | 0.008696 | 0.004144 | 0.017185 | -0.010979 | 0.016188 | -0.005703 | 0.007230 | -0.001526 | 0.014739 | 0.012319 | 0.013859 | 21.206 | No |

**Table S445:** Height $\rightarrow$ Ever used cannabis (74 SNPs, 30 at the stricter selection threshold) (continued)

| | | | | Exposure | | | | | | Outcome | | | | | | | |
|---|---|---|---|---|---|---|---|---|---|---|---|---|---|---|---|---|---|
| SNP | Chr | Position (bp) | EA/OA | $\hat{\gamma}_o$ | SE | $\hat{\gamma}_f$ | SE | $\hat{\gamma}_m$ | SE | $\hat{\beta}_o$ | SE | $\hat{\beta}_f$ | SE | $\hat{\beta}_m$ | SE | $F$ | Strict |
| rs2072593 | 12 | 93970026 | C/T | 0.056006 | 0.010114 | 0.004051 | 0.020202 | -0.018777 | 0.018881 | -0.008638 | 0.008316 | 0.024807 | 0.017062 | -0.012207 | 0.015737 | 30.664 | Yes |
| rs12829636 | 12 | 94639322 | G/A | 0.085904 | 0.018137 | -0.078389 | 0.035423 | -0.083420 | 0.033679 | 0.003454 | 0.015191 | 0.042714 | 0.030168 | -0.040736 | 0.028875 | 22.433 | No |
| rs10778161 | 12 | 102367384 | G/A | 0.045063 | 0.009394 | -0.016912 | 0.018761 | -0.019555 | 0.017279 | 0.003937 | 0.007921 | -0.008600 | 0.016145 | -0.003538 | 0.014772 | 23.011 | No |
| rs4942901 | 13 | 50548415 | T/C | 0.055032 | 0.009617 | -0.027043 | 0.019577 | 0.003686 | 0.017854 | 0.002195 | 0.008107 | 0.004062 | 0.016447 | -0.006082 | 0.015057 | 32.745 | Yes |
| rs2295164 | 14 | 92450384 | T/C | -0.047776 | 0.008496 | 0.041482 | 0.016798 | -0.001718 | 0.015497 | -0.007071 | 0.007239 | 0.015293 | 0.014393 | -0.002796 | 0.013245 | 31.622 | Yes |
| rs12592845 | 15 | 48684958 | T/C | -0.067784 | 0.014536 | 0.022943 | 0.028821 | 0.039249 | 0.026937 | 0.009396 | 0.012011 | 0.022783 | 0.024652 | -0.045725 | 0.023290 | 21.745 | No |
| rs35874463 | 15 | 67457698 | G/A | 0.080600 | 0.017213 | 0.001369 | 0.035040 | 0.012272 | 0.033075 | 0.012679 | 0.014134 | 0.013608 | 0.028512 | -0.032457 | 0.027338 | 21.926 | No |
| rs5742915 | 15 | 74336633 | C/T | 0.039501 | 0.008262 | -0.007920 | 0.016312 | -0.002092 | 0.015112 | -0.004627 | 0.006818 | -0.009627 | 0.013761 | 0.023300 | 0.012807 | 22.858 | No |
| rs4842838 | 15 | 84582124 | T/G | 0.056720 | 0.008263 | 0.015479 | 0.016357 | -0.026576 | 0.015346 | 0.006363 | 0.006811 | -0.005388 | 0.013623 | -0.005526 | 0.012780 | 47.119 | Yes |
| rs1516796 | 15 | 89353798 | A/C | 0.039288 | 0.008578 | -0.001272 | 0.016858 | -0.009328 | 0.015517 | -0.002756 | 0.007172 | 0.006266 | 0.014451 | -0.000907 | 0.013209 | 20.977 | No |
| rs28407189 | 15 | 89400680 | G/A | -0.138346 | 0.023735 | 0.047370 | 0.048157 | -0.080222 | 0.045666 | -0.024565 | 0.018837 | -0.005243 | 0.041211 | 0.043090 | 0.040359 | 33.975 | Yes |
| rs12148547 | 15 | 89446301 | A/G | -0.047538 | 0.009420 | 0.054422 | 0.018609 | -0.003463 | 0.017088 | -0.013191 | 0.007856 | 0.011320 | 0.015795 | 0.011863 | 0.014495 | 25.467 | No |
| rs2871865 | 15 | 99194896 | G/C | -0.075896 | 0.012901 | 0.012448 | 0.025747 | 0.012762 | 0.023822 | 0.012046 | 0.010491 | -0.011378 | 0.021641 | -0.013670 | 0.019776 | 34.609 | Yes |
| rs72755233 | 15 | 100692953 | A/G | -0.067792 | 0.012990 | 0.013854 | 0.025788 | -0.057035 | 0.024164 | 0.001274 | 0.010873 | -0.016843 | 0.022020 | 0.014697 | 0.020512 | 27.236 | No |
| rs78008686 | 16 | 71455088 | T/C | 0.096667 | 0.019265 | -0.143425 | 0.037455 | -0.004307 | 0.035298 | 0.005345 | 0.016247 | -0.033385 | 0.032805 | 0.030657 | 0.031047 | 25.178 | No |
| rs542939 | 17 | 27889986 | C/T | 0.046985 | 0.008690 | -0.024395 | 0.017121 | -0.006971 | 0.015956 | -0.001523 | 0.007116 | -0.026746 | 0.014258 | 0.022513 | 0.013228 | 29.233 | No |
| rs7405472 | 17 | 43222942 | C/G | -0.044347 | 0.009106 | 0.002892 | 0.018116 | 0.025140 | 0.016732 | -0.004155 | 0.007667 | 0.014804 | 0.015335 | -0.010169 | 0.014259 | 23.718 | No |
| rs9905385 | 17 | 59498250 | G/A | -0.063253 | 0.009021 | 0.017280 | 0.017817 | 0.008655 | 0.016324 | 0.003165 | 0.007585 | -0.046217 | 0.015323 | 0.036731 | 0.013937 | 49.165 | Yes |
| rs2854201 | 17 | 61947754 | A/G | 0.053546 | 0.009413 | -0.002523 | 0.018641 | -0.004038 | 0.017185 | -0.004601 | 0.007869 | 0.030530 | 0.015808 | -0.023915 | 0.014483 | 32.359 | Yes |
| rs35699973 | 18 | 20726731 | A/G | 0.059643 | 0.010361 | -0.014914 | 0.020965 | 0.038472 | 0.019123 | 0.002179 | 0.008723 | -0.013196 | 0.017930 | 0.008643 | 0.016298 | 33.137 | Yes |
| rs6054427 | 20 | 6635266 | A/G | -0.047730 | 0.008766 | 0.028634 | 0.017591 | -0.028130 | 0.016171 | 0.010862 | 0.007435 | 0.003725 | 0.015125 | -0.028379 | 0.013909 | 29.647 | No |
| rs143384 | 20 | 34025756 | G/A | 0.068549 | 0.008393 | 0.024968 | 0.016895 | 0.015584 | 0.015716 | -0.001153 | 0.006955 | 0.012845 | 0.014270 | -0.009794 | 0.013313 | 66.706 | Yes |
| rs3827339 | 22 | 33113688 | C/A | -0.052710 | 0.011359 | 0.030721 | 0.022258 | 0.022464 | 0.020529 | 0.012119 | 0.009530 | -0.009479 | 0.018804 | -0.017976 | 0.017590 | 21.533 | No |
| rs112004665 | 22 | 43637078 | T/C | -0.068016 | 0.013478 | 0.052076 | 0.026973 | 0.074933 | 0.024873 | 0.013911 | 0.011249 | -0.013584 | 0.023105 | -0.016793 | 0.021116 | 25.467 | No |

**Table S446:** Height $\rightarrow$ $FEV_1$ (74 SNPs, 30 at the stricter selection threshold)

| | | | | Exposure | | | | | | Outcome | | | | | | | |
| --- | --- | --- | --- | --- | --- | --- | --- | --- | --- | --- | --- | --- | --- | --- | --- | --- | --- |
| SNP | Chr | Position (bp) | EA/OA | $\hat{\gamma}_o$ | SE | $\hat{\gamma}_f$ | SE | $\hat{\gamma}_m$ | SE | $\hat{\beta}_o$ | SE | $\hat{\beta}_f$ | SE | $\hat{\beta}_m$ | SE | $F$ | Strict |
| rs721651 | 1 | 41563329 | C/A | -0.060690 | 0.010260 | 0.021075 | 0.020269 | 0.009006 | 0.018653 | -0.009344 | 0.011579 | -0.012434 | 0.023161 | 0.034241 | 0.021197 | 34.990 | Yes |
| rs945748 | 1 | 103483514 | T/C | -0.043491 | 0.008968 | 0.032649 | 0.017922 | 0.007728 | 0.016822 | 0.007239 | 0.010071 | 0.008282 | 0.020384 | -0.017989 | 0.019025 | 23.518 | No |
| rs61806196 | 1 | 119439951 | T/C | -0.108824 | 0.023418 | 0.122363 | 0.044189 | 0.012165 | 0.042512 | 0.081004 | 0.026323 | -0.068220 | 0.050331 | -0.029339 | 0.048458 | 21.595 | No |
| rs60077625 | 1 | 172098794 | A/G | 0.042251 | 0.009131 | 0.001804 | 0.017959 | -0.006785 | 0.016514 | -0.027062 | 0.010371 | 0.009671 | 0.020619 | 0.034546 | 0.018758 | 21.411 | No |
| rs12048049 | 1 | 218597297 | G/C | 0.048280 | 0.009447 | 0.001287 | 0.018748 | -0.017350 | 0.017264 | 0.015750 | 0.010704 | 0.002652 | 0.021475 | -0.018166 | 0.019636 | 26.118 | No |
| rs6720580 | 2 | 25270433 | C/T | 0.048594 | 0.008610 | -0.012745 | 0.017340 | -0.013117 | 0.015801 | -0.015189 | 0.009799 | 0.000864 | 0.019773 | 0.030063 | 0.017895 | 31.854 | Yes |
| rs3791679 | 2 | 56096892 | G/A | -0.072348 | 0.009832 | 0.016294 | 0.019742 | -0.021444 | 0.018310 | -0.022327 | 0.010982 | 0.009333 | 0.022416 | 0.015830 | 0.020708 | 54.146 | Yes |
| rs114707893 | 2 | 97566051 | T/C | -0.136710 | 0.026858 | 0.077278 | 0.052821 | 0.043739 | 0.049385 | 0.020874 | 0.029910 | -0.099540 | 0.059594 | 0.030235 | 0.055316 | 25.909 | No |
| rs921968 | 2 | 219272294 | T/G | 0.041795 | 0.008377 | -0.035530 | 0.016719 | 0.006683 | 0.015546 | -0.008343 | 0.009371 | 0.018082 | 0.019017 | -0.010089 | 0.017565 | 24.893 | No |
| rs55733211 | 2 | 220177603 | A/G | -0.156139 | 0.029340 | 0.085349 | 0.058089 | 0.045943 | 0.054644 | 0.022694 | 0.033010 | -0.000805 | 0.066316 | -0.021360 | 0.061920 | 28.321 | No |
| rs34855814 | 2 | 239795107 | T/C | -0.039908 | 0.008320 | 0.040431 | 0.016253 | 0.024668 | 0.015312 | 0.014550 | 0.009325 | 0.007139 | 0.018513 | -0.032372 | 0.017322 | 23.008 | No |
| rs2012641 | 3 | 37945154 | T/C | 0.054520 | 0.011421 | -0.023254 | 0.022455 | -0.060421 | 0.020938 | -0.005294 | 0.012847 | 0.019591 | 0.025539 | -0.022173 | 0.023599 | 22.788 | No |
| rs2564923 | 3 | 53103262 | G/A | -0.042782 | 0.008706 | 0.009493 | 0.017220 | 0.007710 | 0.015770 | 0.005025 | 0.009873 | -0.017685 | 0.019706 | 0.016324 | 0.017895 | 24.148 | No |
| rs6764764 | 3 | 134331167 | T/C | -0.041979 | 0.008785 | 0.006804 | 0.017523 | 0.036372 | 0.016148 | 0.006179 | 0.009985 | 0.051399 | 0.020051 | -0.027990 | 0.018287 | 22.834 | No |
| rs1344672 | 3 | 141125705 | G/C | 0.059563 | 0.008262 | 0.014313 | 0.016500 | 0.033567 | 0.015636 | -0.012949 | 0.009226 | 0.015218 | 0.018730 | -0.027211 | 0.017633 | 51.974 | Yes |
| rs764129 | 3 | 185547917 | T/C | 0.045099 | 0.008705 | -0.031237 | 0.017467 | -0.001044 | 0.015884 | -0.012065 | 0.009908 | -0.010655 | 0.020004 | 0.014113 | 0.018053 | 26.841 | No |
| rs13103931 | 4 | 17892400 | G/T | -0.073771 | 0.012267 | -0.018240 | 0.024278 | -0.002452 | 0.022291 | -0.015571 | 0.013842 | 0.004403 | 0.027626 | 0.017803 | 0.025309 | 36.166 | Yes |
| rs17720753 | 4 | 145578667 | C/T | 0.053938 | 0.008346 | -0.001731 | 0.016435 | 0.000215 | 0.015435 | 0.003734 | 0.009316 | -0.001413 | 0.018706 | -0.004364 | 0.017494 | 41.767 | Yes |
| rs35568075 | 4 | 172998242 | G/A | -0.040303 | 0.008647 | 0.017321 | 0.017268 | 0.055976 | 0.015902 | 0.010362 | 0.009813 | -0.007583 | 0.019746 | -0.013648 | 0.018032 | 21.724 | No |
| rs3846512 | 5 | 55022038 | C/T | -0.045433 | 0.008757 | 0.016547 | 0.017284 | 0.009777 | 0.015852 | 0.005354 | 0.009945 | 0.020421 | 0.019801 | -0.010509 | 0.018026 | 26.917 | No |
| rs4916664 | 5 | 88306561 | T/C | -0.043319 | 0.008566 | 0.013542 | 0.016923 | 0.014648 | 0.015502 | 0.008396 | 0.009723 | -0.009122 | 0.019406 | -0.010792 | 0.017608 | 25.574 | No |
| rs74528835 | 5 | 122028219 | G/A | -0.097937 | 0.021368 | 0.043307 | 0.042596 | 0.118188 | 0.041032 | 0.016809 | 0.023907 | 0.039795 | 0.048744 | -0.062815 | 0.046783 | 21.007 | No |
| rs56083751 | 5 | 131664638 | A/T | 0.039877 | 0.008583 | -0.001561 | 0.016903 | -0.003583 | 0.015535 | 0.016765 | 0.009769 | -0.028384 | 0.019350 | -0.024864 | 0.017569 | 21.586 | No |
| rs888678 | 5 | 134409321 | A/G | -0.039791 | 0.008438 | 0.025467 | 0.016690 | 0.008320 | 0.015667 | 0.010056 | 0.009419 | -0.011407 | 0.019016 | -0.006854 | 0.017783 | 22.238 | No |
| rs12198986 | 6 | 7720059 | A/G | 0.050642 | 0.008236 | -0.015788 | 0.016384 | 0.010015 | 0.015301 | -0.020468 | 0.009204 | -0.020068 | 0.018615 | 0.019496 | 0.017286 | 37.808 | Yes |

**Table S446:** Height $\rightarrow$ $\text{FEV}_1$ (74 SNPs, 30 at the stricter selection threshold) (continued)

| | | | | Exposure | | | | | | Outcome | | | | | | | |
|---|---|---|---|---|---|---|---|---|---|---|---|---|---|---|---|---|---|
| SNP | Chr | Position (bp) | EA/OA | $\hat{\gamma}_o$ | SE | $\hat{\gamma}_f$ | SE | $\hat{\gamma}_m$ | SE | $\hat{\beta}_o$ | SE | $\hat{\beta}_f$ | SE | $\hat{\beta}_m$ | SE | $F$ | Strict |
| rs41271299 | 6 | 19839415 | T/C | 0.118654 | 0.018661 | 0.001657 | 0.036630 | 0.023292 | 0.034846 | -0.041079 | 0.020876 | 0.012759 | 0.041672 | 0.000132 | 0.039353 | 40.429 | Yes |
| rs7766641 | 6 | 26184102 | A/G | -0.060900 | 0.009435 | -0.030328 | 0.018715 | 0.025731 | 0.017390 | 0.008932 | 0.010546 | 0.011445 | 0.021218 | 0.014827 | 0.019684 | 41.663 | Yes |
| rs2736171 | 6 | 31595487 | G/A | -0.044327 | 0.008623 | 0.034145 | 0.017312 | -0.026108 | 0.016122 | 0.017690 | 0.009693 | 0.019766 | 0.019759 | -0.033329 | 0.018294 | 26.425 | No |
| rs34942621 | 6 | 33646861 | T/C | -0.064512 | 0.012255 | 0.038371 | 0.024579 | 0.055010 | 0.022921 | 0.016231 | 0.013690 | -0.000612 | 0.028024 | -0.032039 | 0.025956 | 27.711 | No |
| rs2797964 | 6 | 34185755 | T/C | -0.092294 | 0.014724 | 0.031515 | 0.029688 | -0.030223 | 0.027123 | 0.007697 | 0.016489 | 0.034310 | 0.033612 | -0.057615 | 0.030607 | 39.291 | Yes |
| rs9401883 | 6 | 126797111 | G/A | 0.040676 | 0.008526 | -0.012483 | 0.017064 | 0.030332 | 0.015634 | -0.002695 | 0.009706 | -0.003824 | 0.019594 | 0.015264 | 0.017810 | 22.761 | No |
| rs6570507 | 6 | 142679572 | A/G | -0.051327 | 0.009060 | -0.051904 | 0.017839 | 0.035117 | 0.016768 | 0.020074 | 0.010137 | -0.007401 | 0.020321 | 0.019340 | 0.019002 | 32.095 | Yes |
| rs798497 | 7 | 2795957 | G/A | -0.050050 | 0.008864 | -0.022422 | 0.017634 | -0.003661 | 0.016585 | 0.013325 | 0.009951 | 0.008275 | 0.020058 | -0.005595 | 0.018751 | 31.882 | Yes |
| rs520161 | 7 | 28210660 | C/T | -0.051040 | 0.009084 | 0.008804 | 0.018014 | -0.009387 | 0.016961 | 0.018296 | 0.010142 | 0.009940 | 0.020515 | -0.004688 | 0.019199 | 31.569 | Yes |
| rs42041 | 7 | 92246744 | G/C | 0.068559 | 0.009616 | -0.010878 | 0.018930 | 0.004470 | 0.017741 | -0.018166 | 0.010727 | -0.000016 | 0.021515 | 0.008898 | 0.020027 | 50.832 | Yes |
| rs12056672 | 8 | 57177012 | A/G | 0.055769 | 0.010036 | -0.027666 | 0.019981 | 0.011443 | 0.018384 | 0.005175 | 0.011335 | -0.031493 | 0.022741 | 0.025750 | 0.020801 | 30.879 | Yes |
| rs17212354 | 8 | 74097990 | C/T | -0.056936 | 0.012416 | 0.048250 | 0.024248 | 0.056857 | 0.022805 | 0.009068 | 0.013968 | 0.030813 | 0.027591 | -0.034883 | 0.025809 | 21.029 | No |
| rs6470764 | 8 | 130725665 | T/C | -0.053513 | 0.010193 | 0.007093 | 0.020210 | 0.000017 | 0.018917 | 0.003324 | 0.011384 | 0.015092 | 0.022936 | -0.025767 | 0.021376 | 27.562 | No |
| rs733254 | 8 | 135638632 | A/C | -0.046067 | 0.009118 | 0.014804 | 0.018248 | 0.024046 | 0.017110 | 0.012382 | 0.010190 | -0.005649 | 0.020737 | -0.014376 | 0.019354 | 25.526 | No |
| rs11144688 | 9 | 78542286 | A/G | -0.064769 | 0.012761 | 0.015153 | 0.024969 | 0.008357 | 0.023520 | -0.009119 | 0.014226 | -0.001307 | 0.028220 | 0.034307 | 0.026420 | 25.761 | No |
| rs2274692 | 9 | 98224360 | G/C | 0.050500 | 0.008903 | 0.012802 | 0.017848 | -0.029045 | 0.016300 | 0.011861 | 0.010121 | -0.047068 | 0.020439 | 0.015179 | 0.018561 | 32.174 | Yes |
| rs7856267 | 9 | 99131139 | C/T | 0.059198 | 0.010707 | -0.025504 | 0.020968 | 0.000653 | 0.019514 | -0.020250 | 0.012088 | 0.027114 | 0.023952 | 0.002866 | 0.022171 | 30.569 | Yes |
| rs12156470 | 9 | 119150166 | G/T | 0.048958 | 0.010494 | -0.072819 | 0.020528 | -0.007287 | 0.019177 | 0.013901 | 0.011859 | -0.016673 | 0.023472 | -0.000211 | 0.021746 | 21.765 | No |
| rs7466269 | 9 | 133464084 | G/A | -0.043940 | 0.008575 | -0.008515 | 0.017133 | 0.030863 | 0.016120 | 0.012575 | 0.009570 | -0.006229 | 0.019340 | -0.007307 | 0.018093 | 26.257 | No |
| rs7092536 | 10 | 81131332 | C/A | -0.043210 | 0.008685 | 0.026210 | 0.017191 | -0.004988 | 0.015697 | 0.011199 | 0.009819 | -0.012887 | 0.019613 | -0.000273 | 0.017780 | 24.753 | No |
| rs10883103 | 10 | 100220280 | G/A | -0.043356 | 0.008957 | 0.053694 | 0.017822 | 0.017831 | 0.016555 | 0.008183 | 0.010150 | -0.018322 | 0.020381 | 0.002315 | 0.018743 | 23.430 | No |
| rs7952436 | 11 | 67024534 | T/C | -0.136669 | 0.014889 | 0.015404 | 0.029136 | 0.036298 | 0.027368 | 0.023429 | 0.016705 | -0.031255 | 0.033266 | -0.023296 | 0.031024 | 84.258 | Yes |
| rs11049681 | 12 | 28661655 | G/A | -0.054792 | 0.008822 | 0.050591 | 0.017538 | -0.024439 | 0.016504 | 0.021942 | 0.009855 | 0.015802 | 0.019949 | -0.008807 | 0.018636 | 38.574 | Yes |
| rs7959830 | 12 | 66347368 | T/G | -0.065009 | 0.008671 | 0.012622 | 0.017417 | -0.001016 | 0.016030 | -0.005431 | 0.009822 | 0.029298 | 0.019910 | -0.015691 | 0.018178 | 56.209 | Yes |
| rs10748128 | 12 | 69827658 | T/G | 0.040045 | 0.008696 | 0.004144 | 0.017185 | -0.010979 | 0.016188 | -0.004491 | 0.009690 | -0.029714 | 0.019542 | 0.007057 | 0.018287 | 21.206 | No |

**Table S446:** Height $\rightarrow$ $FEV_1$ (74 SNPs, 30 at the stricter selection threshold) (continued)

| | | | | Exposure | | | | | | Outcome | | | | | | | |
|---|---|---|---|---|---|---|---|---|---|---|---|---|---|---|---|---|---|
| SNP | Chr | Position (bp) | EA/OA | $\hat{\gamma}_o$ | SE | $\hat{\gamma}_f$ | SE | $\hat{\gamma}_m$ | SE | $\hat{\beta}_o$ | SE | $\hat{\beta}_f$ | SE | $\hat{\beta}_m$ | SE | $F$ | Strict |
| rs2072593 | 12 | 93970026 | C/T | 0.056006 | 0.010114 | 0.004051 | 0.020202 | -0.018777 | 0.018881 | 0.003253 | 0.011300 | 0.010942 | 0.022888 | -0.019207 | 0.021323 | 30.664 | Yes |
| rs12829636 | 12 | 94639322 | G/A | 0.085904 | 0.018137 | -0.078389 | 0.035423 | -0.083420 | 0.033679 | -0.018292 | 0.020367 | 0.013972 | 0.040257 | 0.024771 | 0.037851 | 22.433 | No |
| rs10778161 | 12 | 102367384 | G/A | 0.045063 | 0.009394 | -0.016912 | 0.018761 | -0.019555 | 0.017279 | 0.007777 | 0.010649 | 0.028184 | 0.021475 | -0.047606 | 0.019609 | 23.011 | No |
| rs4942901 | 13 | 50548415 | T/C | 0.055032 | 0.009617 | -0.027043 | 0.019577 | 0.003686 | 0.017854 | 0.002706 | 0.010884 | 0.053312 | 0.022419 | -0.042890 | 0.020340 | 32.745 | Yes |
| rs2295164 | 14 | 92450384 | T/C | -0.047776 | 0.008496 | 0.041482 | 0.016798 | -0.001718 | 0.015497 | 0.007017 | 0.009690 | 0.026896 | 0.019276 | -0.011748 | 0.017590 | 31.622 | Yes |
| rs12592845 | 15 | 48684958 | T/C | -0.067784 | 0.014536 | 0.022943 | 0.028821 | 0.039249 | 0.026937 | -0.031565 | 0.016189 | 0.048942 | 0.032521 | 0.013718 | 0.030244 | 21.745 | No |
| rs35874463 | 15 | 67457698 | G/A | 0.080600 | 0.017213 | 0.001369 | 0.035040 | 0.012272 | 0.033075 | -0.023950 | 0.019146 | -0.035378 | 0.039501 | 0.047110 | 0.037167 | 21.926 | No |
| rs5742915 | 15 | 74336633 | C/T | 0.039501 | 0.008262 | -0.007920 | 0.016312 | -0.002092 | 0.015112 | 0.005956 | 0.009260 | -0.019049 | 0.018519 | 0.000449 | 0.017080 | 22.858 | No |
| rs4842838 | 15 | 84582124 | T/G | 0.056720 | 0.008263 | 0.015479 | 0.016357 | -0.026576 | 0.015346 | -0.001376 | 0.009231 | -0.013066 | 0.018543 | 0.029279 | 0.017342 | 47.119 | Yes |
| rs1516796 | 15 | 89353798 | A/C | 0.039288 | 0.008578 | -0.001272 | 0.016858 | -0.009328 | 0.015517 | 0.010908 | 0.009745 | 0.000759 | 0.019346 | -0.033056 | 0.017627 | 20.977 | No |
| rs28407189 | 15 | 89400680 | G/A | -0.138346 | 0.023735 | 0.047370 | 0.048157 | -0.080222 | 0.045666 | 0.008221 | 0.026628 | 0.081859 | 0.054807 | -0.047427 | 0.051758 | 33.975 | Yes |
| rs12148547 | 15 | 89446301 | A/G | -0.047538 | 0.009420 | 0.054422 | 0.018609 | -0.003463 | 0.017088 | 0.009304 | 0.010658 | 0.024058 | 0.021346 | -0.033673 | 0.019475 | 25.467 | No |
| rs2871865 | 15 | 99194896 | G/C | -0.075896 | 0.012901 | 0.012448 | 0.025747 | 0.012762 | 0.023822 | -0.003554 | 0.014379 | 0.007420 | 0.029091 | 0.000927 | 0.026866 | 34.609 | Yes |
| rs72755233 | 15 | 100692953 | A/G | -0.067792 | 0.012990 | 0.013854 | 0.025788 | -0.057035 | 0.024164 | -0.046695 | 0.014508 | 0.061809 | 0.029266 | 0.013075 | 0.027342 | 27.236 | No |
| rs78008686 | 16 | 71455088 | T/C | 0.096667 | 0.019265 | -0.143425 | 0.037455 | -0.004307 | 0.035298 | -0.025128 | 0.021700 | 0.012810 | 0.042822 | 0.029897 | 0.040137 | 25.178 | No |
| rs542939 | 17 | 27889986 | C/T | 0.046985 | 0.008690 | -0.024395 | 0.017121 | -0.006971 | 0.015956 | -0.007021 | 0.009698 | -0.006604 | 0.019504 | 0.005148 | 0.018083 | 29.233 | No |
| rs7405472 | 17 | 43222942 | C/G | -0.044347 | 0.009106 | 0.002892 | 0.018116 | 0.025140 | 0.016732 | -0.007901 | 0.010341 | 0.001314 | 0.020746 | 0.009496 | 0.018995 | 23.718 | No |
| rs9905385 | 17 | 59498250 | G/A | -0.063253 | 0.009021 | 0.017280 | 0.017817 | 0.008655 | 0.016324 | 0.037680 | 0.010253 | -0.036221 | 0.020390 | -0.004656 | 0.018543 | 49.165 | Yes |
| rs2854201 | 17 | 61947754 | A/G | 0.053546 | 0.009413 | -0.002523 | 0.018641 | -0.004038 | 0.017185 | 0.008244 | 0.010648 | -0.026522 | 0.021232 | 0.011645 | 0.019386 | 32.359 | Yes |
| rs35699973 | 18 | 20726731 | A/G | 0.059643 | 0.010361 | -0.014914 | 0.020965 | 0.038472 | 0.019123 | -0.030424 | 0.011651 | 0.049868 | 0.023855 | -0.036647 | 0.021630 | 33.137 | Yes |
| rs6054427 | 20 | 6635266 | A/G | -0.047730 | 0.008766 | 0.028634 | 0.017591 | -0.028130 | 0.016171 | 0.012892 | 0.009962 | 0.026830 | 0.020167 | -0.011146 | 0.018365 | 29.647 | No |
| rs143384 | 20 | 34025756 | G/A | 0.068549 | 0.008393 | 0.024968 | 0.016895 | 0.015584 | 0.015716 | -0.034375 | 0.009370 | -0.011496 | 0.019151 | 0.027925 | 0.017765 | 66.706 | Yes |
| rs3827339 | 22 | 33113688 | C/A | -0.052710 | 0.011359 | 0.030721 | 0.022258 | 0.022464 | 0.020529 | 0.006955 | 0.012844 | 0.042694 | 0.025477 | -0.038437 | 0.023399 | 21.533 | No |
| rs112004665 | 22 | 43637078 | T/C | -0.068016 | 0.013478 | 0.052076 | 0.026973 | 0.074933 | 0.024873 | 0.021061 | 0.015226 | -0.004301 | 0.030767 | -0.031061 | 0.028311 | 25.467 | No |

**Table S447:** Height $\rightarrow$ Hay fever (74 SNPs, 30 at the stricter selection threshold)

| | | | | Exposure | | | | | | Outcome | | | | | | | |
|---|---|---|---|---|---|---|---|---|---|---|---|---|---|---|---|---|---|
| SNP | Chr | Position (bp) | EA/OA | $\hat{\gamma}_o$ | SE | $\hat{\gamma}_f$ | SE | $\hat{\gamma}_m$ | SE | $\hat{\beta}_o$ | SE | $\hat{\beta}_f$ | SE | $\hat{\beta}_m$ | SE | $F$ | Strict |
| rs721651 | 1 | 41563329 | C/A | -0.060690 | 0.010260 | 0.021075 | 0.020269 | 0.009006 | 0.018653 | 0.005912 | 0.005010 | -0.000028 | 0.010283 | -0.010775 | 0.009416 | 34.990 | Yes |
| rs945748 | 1 | 103483514 | T/C | -0.043491 | 0.008968 | 0.032649 | 0.017922 | 0.007728 | 0.016822 | -0.004157 | 0.004362 | 0.011537 | 0.009055 | -0.005322 | 0.008506 | 23.518 | No |
| rs61806196 | 1 | 119439951 | T/C | -0.108824 | 0.023418 | 0.122363 | 0.044189 | 0.012165 | 0.042512 | 0.000476 | 0.011393 | -0.006548 | 0.022147 | 0.011218 | 0.021235 | 21.595 | No |
| rs60077625 | 1 | 172098794 | A/G | 0.042251 | 0.009131 | 0.001804 | 0.017959 | -0.006785 | 0.016514 | -0.001728 | 0.004519 | 0.010234 | 0.009050 | -0.003042 | 0.008250 | 21.411 | No |
| rs12048049 | 1 | 218597297 | G/C | 0.048280 | 0.009447 | 0.001287 | 0.018748 | -0.017350 | 0.017264 | -0.002782 | 0.004644 | 0.011354 | 0.009521 | -0.009865 | 0.008778 | 26.118 | No |
| rs6720580 | 2 | 25270433 | C/T | 0.048594 | 0.008610 | -0.012745 | 0.017340 | -0.013117 | 0.015801 | 0.001729 | 0.004260 | -0.001052 | 0.008782 | -0.003013 | 0.007998 | 31.854 | Yes |
| rs3791679 | 2 | 56096892 | G/A | -0.072348 | 0.009832 | 0.016294 | 0.019742 | -0.021444 | 0.018310 | 0.004664 | 0.004772 | 0.004101 | 0.009920 | -0.011245 | 0.009210 | 54.146 | Yes |
| rs114707893 | 2 | 97566051 | T/C | -0.136710 | 0.026858 | 0.077278 | 0.052821 | 0.043739 | 0.049385 | -0.000921 | 0.012940 | 0.002514 | 0.026654 | -0.002538 | 0.024997 | 25.909 | No |
| rs921968 | 2 | 219272294 | T/G | 0.041795 | 0.008377 | -0.035530 | 0.016719 | 0.006683 | 0.015546 | -0.005422 | 0.004064 | 0.017919 | 0.008380 | -0.012537 | 0.007800 | 24.893 | No |
| rs55733211 | 2 | 220177603 | A/G | -0.156139 | 0.029340 | 0.085349 | 0.058089 | 0.045943 | 0.054644 | -0.009391 | 0.014251 | -0.015026 | 0.029340 | 0.022677 | 0.027790 | 28.321 | No |
| rs34855814 | 2 | 239795107 | T/C | -0.039908 | 0.008320 | 0.040431 | 0.016253 | 0.024668 | 0.015312 | -0.004007 | 0.004042 | 0.014070 | 0.008236 | -0.007833 | 0.007739 | 23.008 | No |
| rs2012641 | 3 | 37945154 | T/C | 0.054520 | 0.011421 | -0.023254 | 0.022455 | -0.060421 | 0.020938 | 0.006449 | 0.005591 | -0.015399 | 0.011296 | 0.008782 | 0.010452 | 22.788 | No |
| rs2564923 | 3 | 53103262 | G/A | -0.042782 | 0.008706 | 0.009493 | 0.017220 | 0.007710 | 0.015770 | -0.001874 | 0.004290 | 0.001318 | 0.008742 | 0.003443 | 0.007964 | 24.148 | No |
| rs6764764 | 3 | 134331167 | T/C | -0.041979 | 0.008785 | 0.006804 | 0.017523 | 0.036372 | 0.016148 | 0.000899 | 0.004331 | -0.006725 | 0.008896 | 0.006483 | 0.008155 | 22.834 | No |
| rs1344672 | 3 | 141125705 | G/C | 0.059563 | 0.008262 | 0.014313 | 0.016500 | 0.033567 | 0.015636 | 0.000092 | 0.003997 | -0.009947 | 0.008289 | 0.019577 | 0.007824 | 51.974 | Yes |
| rs764129 | 3 | 185547917 | T/C | 0.045099 | 0.008705 | -0.031237 | 0.017467 | -0.001044 | 0.015884 | -0.002855 | 0.004330 | -0.012465 | 0.008873 | 0.020427 | 0.008049 | 26.841 | No |
| rs13103931 | 4 | 17892400 | G/T | -0.073771 | 0.012267 | -0.018240 | 0.024278 | -0.002452 | 0.022291 | 0.006733 | 0.006026 | -0.022769 | 0.012088 | 0.001366 | 0.011160 | 36.166 | Yes |
| rs17720753 | 4 | 145578667 | C/T | 0.053938 | 0.008346 | -0.001731 | 0.016435 | 0.000215 | 0.015435 | -0.004256 | 0.004040 | 0.004607 | 0.008315 | 0.004626 | 0.007796 | 41.767 | Yes |
| rs35568075 | 4 | 172998242 | G/A | -0.040303 | 0.008647 | 0.017321 | 0.017268 | 0.055976 | 0.015902 | 0.000702 | 0.004276 | -0.007639 | 0.008765 | 0.007157 | 0.008039 | 21.724 | No |
| rs3846512 | 5 | 55022038 | C/T | -0.045433 | 0.008757 | 0.016547 | 0.017284 | 0.009777 | 0.015852 | -0.004671 | 0.004342 | -0.003497 | 0.008788 | 0.013675 | 0.008031 | 26.917 | No |
| rs4916664 | 5 | 88306561 | T/C | -0.043319 | 0.008566 | 0.013542 | 0.016923 | 0.014648 | 0.015502 | 0.002184 | 0.004246 | 0.008394 | 0.008585 | -0.010648 | 0.007820 | 25.574 | No |
| rs74528835 | 5 | 122028219 | G/A | -0.097937 | 0.021368 | 0.043307 | 0.042596 | 0.118188 | 0.041032 | -0.008352 | 0.010451 | -0.003154 | 0.021694 | 0.018253 | 0.020704 | 21.007 | No |
| rs56083751 | 5 | 131664638 | A/T | 0.039877 | 0.008583 | -0.001561 | 0.016903 | -0.003583 | 0.015535 | -0.008273 | 0.004244 | 0.005880 | 0.008559 | 0.003658 | 0.007821 | 21.586 | No |
| rs888678 | 5 | 134409321 | A/G | -0.039791 | 0.008438 | 0.025467 | 0.016690 | 0.008320 | 0.015667 | -0.000962 | 0.004078 | 0.010169 | 0.008472 | -0.007212 | 0.007957 | 22.238 | No |
| rs12198986 | 6 | 7720059 | A/G | 0.050642 | 0.008236 | -0.015788 | 0.016384 | 0.010015 | 0.015301 | -0.008622 | 0.003991 | 0.021026 | 0.008240 | -0.004864 | 0.007730 | 37.808 | Yes |

**Table S447:** Height → Hay fever (74 SNPs, 30 at the stricter selection threshold) (continued)

| | | | | Exposure | | | | | | Outcome | | | | | | | |
|---|---|---|---|---|---|---|---|---|---|---|---|---|---|---|---|---|---|
| SNP | Chr | Position (bp) | EA/OA | $\hat{\gamma}_o$ | SE | $\hat{\gamma}_f$ | SE | $\hat{\gamma}_m$ | SE | $\hat{\beta}_o$ | SE | $\hat{\beta}_f$ | SE | $\hat{\beta}_m$ | SE | $F$ | Strict |
| rs41271299 | 6 | 19839415 | T/C | 0.118654 | 0.018661 | 0.001657 | 0.036630 | 0.023292 | 0.034846 | -0.000622 | 0.008983 | -0.004291 | 0.018340 | 0.010072 | 0.017343 | 40.429 | Yes |
| rs7766641 | 6 | 26184102 | A/G | -0.060900 | 0.009435 | -0.030328 | 0.018715 | 0.025731 | 0.017390 | 0.007948 | 0.004556 | 0.004306 | 0.009378 | -0.010417 | 0.008758 | 41.663 | Yes |
| rs2736171 | 6 | 31595487 | G/A | -0.044327 | 0.008623 | 0.034145 | 0.017312 | -0.026108 | 0.016122 | -0.011492 | 0.004191 | 0.007929 | 0.008762 | 0.006722 | 0.008172 | 26.425 | No |
| rs34942621 | 6 | 33646861 | T/C | -0.064512 | 0.012255 | 0.038371 | 0.024579 | 0.055010 | 0.022921 | -0.010792 | 0.005927 | 0.011254 | 0.012412 | 0.002525 | 0.011524 | 27.711 | No |
| rs2797964 | 6 | 34185755 | T/C | -0.092294 | 0.014724 | 0.031515 | 0.029688 | -0.030223 | 0.027123 | 0.006928 | 0.007128 | -0.012717 | 0.014718 | 0.003031 | 0.013470 | 39.291 | Yes |
| rs9401883 | 6 | 126797111 | G/A | 0.040676 | 0.008526 | -0.012483 | 0.017064 | 0.030332 | 0.015634 | -0.004319 | 0.004226 | 0.015955 | 0.008721 | 0.000022 | 0.007952 | 22.761 | No |
| rs6570507 | 6 | 142679572 | A/G | -0.051327 | 0.009060 | -0.051904 | 0.017839 | 0.035117 | 0.016768 | 0.002076 | 0.004391 | -0.012037 | 0.008980 | 0.009576 | 0.008384 | 32.095 | Yes |
| rs798497 | 7 | 2795957 | G/A | -0.050050 | 0.008864 | -0.022422 | 0.017634 | -0.003661 | 0.016585 | 0.000089 | 0.004310 | 0.003106 | 0.008891 | -0.007252 | 0.008360 | 31.882 | Yes |
| rs520161 | 7 | 28210660 | C/T | -0.051040 | 0.009084 | 0.008804 | 0.018014 | -0.009387 | 0.016961 | 0.003520 | 0.004383 | 0.003775 | 0.009015 | -0.010100 | 0.008449 | 31.569 | Yes |
| rs42041 | 7 | 92246744 | G/C | 0.068559 | 0.009616 | -0.010878 | 0.018930 | 0.004470 | 0.017741 | -0.002921 | 0.004644 | 0.007728 | 0.009520 | -0.003082 | 0.008937 | 50.832 | Yes |
| rs12056672 | 8 | 57177012 | A/G | 0.055769 | 0.010036 | -0.027666 | 0.019981 | 0.011443 | 0.018384 | 0.000522 | 0.004937 | 0.014121 | 0.010104 | -0.013374 | 0.009282 | 30.879 | Yes |
| rs17212354 | 8 | 74097990 | C/T | -0.056936 | 0.012416 | 0.048250 | 0.024248 | 0.056857 | 0.022805 | -0.001638 | 0.006060 | -0.008461 | 0.012316 | 0.013217 | 0.011528 | 21.029 | No |
| rs6470764 | 8 | 130725665 | T/C | -0.053513 | 0.010193 | 0.007093 | 0.020210 | 0.000017 | 0.018917 | 0.000005 | 0.004932 | 0.005462 | 0.010133 | -0.010104 | 0.009532 | 27.562 | No |
| rs733254 | 8 | 135638632 | A/C | -0.046067 | 0.009118 | 0.014804 | 0.018248 | 0.024046 | 0.017110 | -0.005905 | 0.004416 | 0.026326 | 0.009153 | -0.017622 | 0.008546 | 25.526 | No |
| rs11144688 | 9 | 78542286 | A/G | -0.064769 | 0.012761 | 0.015153 | 0.024969 | 0.008357 | 0.023520 | 0.009169 | 0.006154 | -0.011662 | 0.012598 | -0.004107 | 0.011885 | 25.761 | No |
| rs2274692 | 9 | 98224360 | G/C | 0.050500 | 0.008903 | 0.012802 | 0.017848 | -0.029045 | 0.016300 | 0.000686 | 0.004403 | -0.004610 | 0.009083 | 0.004032 | 0.008275 | 32.174 | Yes |
| rs7856267 | 9 | 99131139 | C/T | 0.059198 | 0.010707 | -0.025504 | 0.020968 | 0.000653 | 0.019514 | 0.005412 | 0.005259 | 0.005044 | 0.010699 | -0.013653 | 0.009897 | 30.569 | Yes |
| rs12156470 | 9 | 119150166 | G/T | 0.048958 | 0.010494 | -0.072819 | 0.020528 | -0.007287 | 0.019177 | 0.005287 | 0.005186 | -0.004607 | 0.010414 | -0.008165 | 0.009659 | 21.765 | No |
| rs7466269 | 9 | 133464084 | G/A | -0.043940 | 0.008575 | -0.008515 | 0.017133 | 0.030863 | 0.016120 | 0.001733 | 0.004154 | -0.010247 | 0.008621 | 0.003926 | 0.008088 | 26.257 | No |
| rs7092536 | 10 | 81131332 | C/A | -0.043210 | 0.008685 | 0.026210 | 0.017191 | -0.004988 | 0.015697 | 0.006362 | 0.004285 | -0.003648 | 0.008699 | -0.010803 | 0.007903 | 24.753 | No |
| rs10883103 | 10 | 100220280 | G/A | -0.043356 | 0.008957 | 0.053694 | 0.017822 | 0.017831 | 0.016555 | -0.001698 | 0.004427 | 0.002285 | 0.009034 | 0.001825 | 0.008353 | 23.430 | No |
| rs7952436 | 11 | 67024534 | T/C | -0.136669 | 0.014889 | 0.015404 | 0.029136 | 0.036298 | 0.027368 | 0.004285 | 0.007233 | -0.019762 | 0.014713 | 0.019108 | 0.013819 | 84.258 | Yes |
| rs11049681 | 12 | 28661655 | G/A | -0.054792 | 0.008822 | 0.050591 | 0.017538 | -0.024439 | 0.016504 | -0.001019 | 0.004276 | 0.007226 | 0.008840 | -0.006473 | 0.008317 | 38.574 | Yes |
| rs7959830 | 12 | 66347368 | T/G | -0.065009 | 0.008671 | 0.012622 | 0.017417 | -0.001016 | 0.016030 | -0.000389 | 0.004296 | 0.007858 | 0.008758 | -0.005535 | 0.008026 | 56.209 | Yes |
| rs10748128 | 12 | 69827658 | T/G | 0.040045 | 0.008696 | 0.004144 | 0.017185 | -0.010979 | 0.016188 | 0.004128 | 0.004209 | -0.017594 | 0.008700 | 0.006883 | 0.008197 | 21.206 | No |

**Table S447:** Height → Hay fever (74 SNPs, 30 at the stricter selection threshold) (continued)

| | | | | Exposure | | | | | | Outcome | | | | | | | |
|---|---|---|---|---|---|---|---|---|---|---|---|---|---|---|---|---|---|
| SNP | Chr | Position (bp) | EA/OA | $\hat{\gamma}_o$ | SE | $\hat{\gamma}_f$ | SE | $\hat{\gamma}_m$ | SE | $\hat{\beta}_o$ | SE | $\hat{\beta}_f$ | SE | $\hat{\beta}_m$ | SE | $F$ | Strict |
| rs2072593 | 12 | 93970026 | C/T | 0.056006 | 0.010114 | 0.004051 | 0.020202 | -0.018777 | 0.018881 | -0.005489 | 0.004902 | -0.001896 | 0.010170 | 0.013472 | 0.009495 | 30.664 | Yes |
| rs12829636 | 12 | 94639322 | G/A | 0.085904 | 0.018137 | -0.078389 | 0.035423 | -0.083420 | 0.033679 | 0.002385 | 0.008820 | 0.004655 | 0.017784 | -0.009966 | 0.016811 | 22.433 | No |
| rs10778161 | 12 | 102367384 | G/A | 0.045063 | 0.009394 | -0.016912 | 0.018761 | -0.019555 | 0.017279 | 0.002493 | 0.004648 | 0.018493 | 0.009537 | -0.024526 | 0.008727 | 23.011 | No |
| rs4942901 | 13 | 50548415 | T/C | 0.055032 | 0.009617 | -0.027043 | 0.019577 | 0.003686 | 0.017854 | -0.006739 | 0.004750 | 0.012940 | 0.009825 | 0.002636 | 0.008967 | 32.745 | Yes |
| rs2295164 | 14 | 92450384 | T/C | -0.047776 | 0.008496 | 0.041482 | 0.016798 | -0.001718 | 0.015497 | -0.001988 | 0.004226 | -0.021554 | 0.008527 | 0.026293 | 0.007810 | 31.622 | Yes |
| rs12592845 | 15 | 48684958 | T/C | -0.067784 | 0.014536 | 0.022943 | 0.028821 | 0.039249 | 0.026937 | -0.003824 | 0.007065 | 0.009328 | 0.014637 | -0.001312 | 0.013626 | 21.745 | No |
| rs35874463 | 15 | 67457698 | G/A | 0.080600 | 0.017213 | 0.001369 | 0.035040 | 0.012272 | 0.033075 | 0.008663 | 0.008344 | 0.001385 | 0.017280 | -0.003261 | 0.016276 | 21.926 | No |
| rs5742915 | 15 | 74336633 | C/T | 0.039501 | 0.008262 | -0.007920 | 0.016312 | -0.002092 | 0.015112 | -0.000108 | 0.004017 | -0.000097 | 0.008228 | 0.004604 | 0.007615 | 22.858 | No |
| rs4842838 | 15 | 84582124 | T/G | 0.056720 | 0.008263 | 0.015479 | 0.016357 | -0.026576 | 0.015346 | -0.006448 | 0.004006 | 0.008056 | 0.008263 | 0.001179 | 0.007767 | 47.119 | Yes |
| rs1516796 | 15 | 89353798 | A/C | 0.039288 | 0.008578 | -0.001272 | 0.016858 | -0.009328 | 0.015517 | 0.003250 | 0.004238 | -0.006591 | 0.008540 | 0.002850 | 0.007818 | 20.977 | No |
| rs28407189 | 15 | 89400680 | G/A | -0.138346 | 0.023735 | 0.047370 | 0.048157 | -0.080222 | 0.045666 | -0.008367 | 0.011572 | 0.003953 | 0.024339 | 0.015575 | 0.023203 | 33.975 | Yes |
| rs12148547 | 15 | 89446301 | A/G | -0.047538 | 0.009420 | 0.054422 | 0.018609 | -0.003463 | 0.017088 | -0.003957 | 0.004637 | 0.002078 | 0.009407 | 0.005590 | 0.008621 | 25.467 | No |
| rs2871865 | 15 | 99194896 | G/C | -0.075896 | 0.012901 | 0.012448 | 0.025747 | 0.012762 | 0.023822 | 0.004825 | 0.006242 | 0.003798 | 0.012829 | -0.012836 | 0.011903 | 34.609 | Yes |
| rs72755233 | 15 | 100692953 | A/G | -0.067792 | 0.012990 | 0.013854 | 0.025788 | -0.057035 | 0.024164 | -0.011192 | 0.006294 | 0.042677 | 0.013006 | -0.016093 | 0.012219 | 27.236 | No |
| rs78008686 | 16 | 71455088 | T/C | 0.096667 | 0.019265 | -0.143425 | 0.037455 | -0.004307 | 0.035298 | -0.005233 | 0.009308 | 0.015409 | 0.018845 | 0.003798 | 0.017835 | 25.178 | No |
| rs542939 | 17 | 27889986 | C/T | 0.046985 | 0.008690 | -0.024395 | 0.017121 | -0.006971 | 0.015956 | 0.001267 | 0.004207 | -0.002144 | 0.008704 | 0.000470 | 0.008103 | 29.233 | No |
| rs7405472 | 17 | 43222942 | C/G | -0.044347 | 0.009106 | 0.002892 | 0.018116 | 0.025140 | 0.016732 | -0.002614 | 0.004503 | 0.009798 | 0.009201 | -0.002555 | 0.008464 | 23.718 | No |
| rs9905385 | 17 | 59498250 | G/A | -0.063253 | 0.009021 | 0.017280 | 0.017817 | 0.008655 | 0.016324 | -0.001317 | 0.004471 | -0.005733 | 0.009017 | 0.007625 | 0.008204 | 49.165 | Yes |
| rs2854201 | 17 | 61947754 | A/G | 0.053546 | 0.009413 | -0.002523 | 0.018641 | -0.004038 | 0.017185 | -0.013311 | 0.004639 | 0.014635 | 0.009294 | 0.009416 | 0.008533 | 32.359 | Yes |
| rs35699973 | 18 | 20726731 | A/G | 0.059643 | 0.010361 | -0.014914 | 0.020965 | 0.038472 | 0.019123 | 0.000753 | 0.005070 | -0.012750 | 0.010536 | 0.011673 | 0.009607 | 33.137 | Yes |
| rs6054427 | 20 | 6635266 | A/G | -0.047730 | 0.008766 | 0.028634 | 0.017591 | -0.028130 | 0.016171 | 0.004284 | 0.004338 | -0.007785 | 0.008915 | -0.000433 | 0.008156 | 29.647 | No |
| rs143384 | 20 | 34025756 | G/A | 0.068549 | 0.008393 | 0.024968 | 0.016895 | 0.015584 | 0.015716 | -0.004280 | 0.004067 | 0.021215 | 0.008484 | -0.011910 | 0.007933 | 66.706 | Yes |
| rs3827339 | 22 | 33113688 | C/A | -0.052710 | 0.011359 | 0.030721 | 0.022258 | 0.022464 | 0.020529 | 0.002082 | 0.005576 | 0.035539 | 0.011224 | -0.040023 | 0.010327 | 21.533 | No |
| rs112004665 | 22 | 43637078 | T/C | -0.068016 | 0.013478 | 0.052076 | 0.026973 | 0.074933 | 0.024873 | -0.010834 | 0.006588 | 0.009156 | 0.013525 | 0.009791 | 0.012473 | 25.467 | No |

**Table S448:** Height $\rightarrow$ HDL cholesterol (74 SNPs, 30 at the stricter selection threshold)

| | | | | Exposure | | | | | | Outcome | | | | | | | |
|---|---|---|---|---|---|---|---|---|---|---|---|---|---|---|---|---|---|
| SNP | Chr | Position (bp) | EA/OA | $\hat{\gamma}_o$ | SE | $\hat{\gamma}_f$ | SE | $\hat{\gamma}_m$ | SE | $\hat{\beta}_o$ | SE | $\hat{\beta}_f$ | SE | $\hat{\beta}_m$ | SE | $F$ | Strict |
| rs721651 | 1 | 41563329 | C/A | -0.060690 | 0.010260 | 0.021075 | 0.020269 | 0.009006 | 0.018653 | 0.011409 | 0.013030 | -0.021345 | 0.026384 | 0.015235 | 0.024227 | 34.990 | Yes |
| rs945748 | 1 | 103483514 | T/C | -0.043491 | 0.008968 | 0.032649 | 0.017922 | 0.007728 | 0.016822 | 0.013231 | 0.011358 | -0.022000 | 0.023065 | -0.003578 | 0.021609 | 23.518 | No |
| rs61806196 | 1 | 119439951 | T/C | -0.108824 | 0.023418 | 0.122363 | 0.044189 | 0.012165 | 0.042512 | -0.046904 | 0.029610 | 0.084363 | 0.056889 | 0.028300 | 0.054538 | 21.595 | No |
| rs60077625 | 1 | 172098794 | A/G | 0.042251 | 0.009131 | 0.001804 | 0.017959 | -0.006785 | 0.016514 | 0.004250 | 0.011720 | 0.002741 | 0.023447 | -0.009493 | 0.021391 | 21.411 | No |
| rs12048049 | 1 | 218597297 | G/C | 0.048280 | 0.009447 | 0.001287 | 0.018748 | -0.017350 | 0.017264 | 0.001983 | 0.012061 | -0.012576 | 0.024300 | -0.006426 | 0.022309 | 26.118 | No |
| rs6720580 | 2 | 25270433 | C/T | 0.048594 | 0.008610 | -0.012745 | 0.017340 | -0.013117 | 0.015801 | 0.005239 | 0.011082 | 0.009731 | 0.022498 | -0.005521 | 0.020370 | 31.854 | Yes |
| rs3791679 | 2 | 56096892 | G/A | -0.072348 | 0.009832 | 0.016294 | 0.019742 | -0.021444 | 0.018310 | 0.004908 | 0.012430 | 0.009860 | 0.025474 | 0.000526 | 0.023553 | 54.146 | Yes |
| rs114707893 | 2 | 97566051 | T/C | -0.136710 | 0.026858 | 0.077278 | 0.052821 | 0.043739 | 0.049385 | -0.029808 | 0.033642 | -0.043975 | 0.067704 | 0.089271 | 0.062523 | 25.909 | No |
| rs921968 | 2 | 219272294 | T/G | 0.041795 | 0.008377 | -0.035530 | 0.016719 | 0.006683 | 0.015546 | -0.012119 | 0.010591 | 0.012527 | 0.021531 | 0.001195 | 0.019994 | 24.893 | No |
| rs55733211 | 2 | 220177603 | A/G | -0.156139 | 0.029340 | 0.085349 | 0.058089 | 0.045943 | 0.054644 | -0.004069 | 0.037413 | 0.027343 | 0.075213 | -0.010637 | 0.071036 | 28.321 | No |
| rs34855814 | 2 | 239795107 | T/C | -0.039908 | 0.008320 | 0.040431 | 0.016253 | 0.024668 | 0.015312 | 0.001837 | 0.010543 | 0.014940 | 0.021046 | -0.030354 | 0.019742 | 23.008 | No |
| rs2012641 | 3 | 37945154 | T/C | 0.054520 | 0.011421 | -0.023254 | 0.022455 | -0.060421 | 0.020938 | -0.005783 | 0.014494 | 0.022842 | 0.029015 | -0.013858 | 0.026848 | 22.788 | No |
| rs2564923 | 3 | 53103262 | G/A | -0.042782 | 0.008706 | 0.009493 | 0.017220 | 0.007710 | 0.015770 | 0.016765 | 0.011121 | -0.042330 | 0.022423 | -0.022461 | 0.020514 | 24.148 | No |
| rs6764764 | 3 | 134331167 | T/C | -0.041979 | 0.008785 | 0.006804 | 0.017523 | 0.036372 | 0.016148 | -0.017323 | 0.011244 | 0.033773 | 0.022751 | -0.004353 | 0.020868 | 22.834 | No |
| rs1344672 | 3 | 141125705 | G/C | 0.059563 | 0.008262 | 0.014313 | 0.016500 | 0.033567 | 0.015636 | -0.012627 | 0.010416 | 0.011885 | 0.021277 | 0.000337 | 0.020080 | 51.974 | Yes |
| rs764129 | 3 | 185547917 | T/C | 0.045099 | 0.008705 | -0.031237 | 0.017467 | -0.001044 | 0.015884 | -0.021988 | 0.011168 | 0.028872 | 0.022677 | -0.000163 | 0.020484 | 26.841 | No |
| rs13103931 | 4 | 17892400 | G/T | -0.073771 | 0.012267 | -0.018240 | 0.024278 | -0.002452 | 0.022291 | -0.018773 | 0.015569 | 0.064596 | 0.031519 | -0.057424 | 0.028908 | 36.166 | Yes |
| rs17720753 | 4 | 145578667 | C/T | 0.053938 | 0.008346 | -0.001731 | 0.016435 | 0.000215 | 0.015435 | 0.004739 | 0.010507 | -0.027193 | 0.021290 | 0.015072 | 0.019968 | 41.767 | Yes |
| rs35568075 | 4 | 172998242 | G/A | -0.040303 | 0.008647 | 0.017321 | 0.017268 | 0.055976 | 0.015902 | -0.008792 | 0.011093 | 0.022402 | 0.022439 | -0.004337 | 0.020547 | 21.724 | No |
| rs3846512 | 5 | 55022038 | C/T | -0.045433 | 0.008757 | 0.016547 | 0.017284 | 0.009777 | 0.015852 | 0.018834 | 0.011192 | 0.010482 | 0.022549 | -0.034801 | 0.020593 | 26.917 | No |
| rs4916664 | 5 | 88306561 | T/C | -0.043319 | 0.008566 | 0.013542 | 0.016923 | 0.014648 | 0.015502 | 0.000150 | 0.010948 | -0.016043 | 0.022049 | 0.012527 | 0.020103 | 25.574 | No |
| rs74528835 | 5 | 122028219 | G/A | -0.097937 | 0.021368 | 0.043307 | 0.042596 | 0.118188 | 0.041032 | -0.039073 | 0.026763 | -0.016184 | 0.055003 | 0.110284 | 0.052462 | 21.007 | No |
| rs56083751 | 5 | 131664638 | A/T | 0.039877 | 0.008583 | -0.001561 | 0.016903 | -0.003583 | 0.015535 | 0.008816 | 0.010969 | -0.013380 | 0.021941 | 0.001926 | 0.020048 | 21.586 | No |
| rs888678 | 5 | 134409321 | A/G | -0.039791 | 0.008438 | 0.025467 | 0.016690 | 0.008320 | 0.015667 | -0.008365 | 0.010611 | 0.003203 | 0.021544 | -0.005966 | 0.020147 | 22.238 | No |
| rs12198986 | 6 | 7720059 | A/G | 0.050642 | 0.008236 | -0.015788 | 0.016384 | 0.010015 | 0.015301 | 0.003441 | 0.010383 | 0.017698 | 0.021151 | -0.018474 | 0.019779 | 37.808 | Yes |

**Table S448:** Height → HDL cholesterol (74 SNPs, 30 at the stricter selection threshold) (continued)

| | | | | Exposure | | | | | | Outcome | | | | | | | |
|---|---|---|---|---|---|---|---|---|---|---|---|---|---|---|---|---|---|
| SNP | Chr | Position (bp) | EA/OA | $\hat{\gamma}_o$ | SE | $\hat{\gamma}_f$ | SE | $\hat{\gamma}_m$ | SE | $\hat{\beta}_o$ | SE | $\hat{\beta}_f$ | SE | $\hat{\beta}_m$ | SE | $F$ | Strict |
| rs41271299 | 6 | 19839415 | T/C | 0.118654 | 0.018661 | 0.001657 | 0.036630 | 0.023292 | 0.034846 | -0.008883 | 0.023383 | 0.009390 | 0.046938 | -0.022154 | 0.044687 | 40.429 | Yes |
| rs7766641 | 6 | 26184102 | A/G | -0.060900 | 0.009435 | -0.030328 | 0.018715 | 0.025731 | 0.017390 | -0.001272 | 0.011913 | 0.010002 | 0.024173 | 0.014267 | 0.022493 | 41.663 | Yes |
| rs2736171 | 6 | 31595487 | G/A | -0.044327 | 0.008623 | 0.034145 | 0.017312 | -0.026108 | 0.016122 | 0.011672 | 0.010926 | -0.009826 | 0.022438 | 0.005157 | 0.020833 | 26.425 | No |
| rs34942621 | 6 | 33646861 | T/C | -0.064512 | 0.012255 | 0.038371 | 0.024579 | 0.055010 | 0.022921 | -0.021688 | 0.015563 | 0.018707 | 0.031850 | 0.012001 | 0.029477 | 27.711 | No |
| rs2797964 | 6 | 34185755 | T/C | -0.092294 | 0.014724 | 0.031515 | 0.029688 | -0.030223 | 0.027123 | 0.021967 | 0.018624 | -0.032239 | 0.038028 | 0.037405 | 0.034849 | 39.291 | Yes |
| rs9401883 | 6 | 126797111 | G/A | 0.040676 | 0.008526 | -0.012483 | 0.017064 | 0.030332 | 0.015634 | 0.005476 | 0.010920 | -0.007864 | 0.022205 | 0.014134 | 0.020216 | 22.761 | No |
| rs6570507 | 6 | 142679572 | A/G | -0.051327 | 0.009060 | -0.051904 | 0.017839 | 0.035117 | 0.016768 | 0.007765 | 0.011465 | 0.012379 | 0.023213 | -0.016190 | 0.021797 | 32.095 | Yes |
| rs798497 | 7 | 2795957 | G/A | -0.050050 | 0.008864 | -0.022422 | 0.017634 | -0.003661 | 0.016585 | 0.004889 | 0.011253 | -0.019022 | 0.022916 | 0.018697 | 0.021405 | 31.882 | Yes |
| rs520161 | 7 | 28210660 | C/T | -0.051040 | 0.009084 | 0.008804 | 0.018014 | -0.009387 | 0.016961 | -0.004144 | 0.011446 | 0.007368 | 0.023296 | 0.020572 | 0.021816 | 31.569 | Yes |
| rs42041 | 7 | 92246744 | G/C | 0.068559 | 0.009616 | -0.010878 | 0.018930 | 0.004470 | 0.017741 | 0.007182 | 0.012129 | 0.000548 | 0.024411 | -0.015767 | 0.022883 | 50.832 | Yes |
| rs12056672 | 8 | 57177012 | A/G | 0.055769 | 0.010036 | -0.027666 | 0.019981 | 0.011443 | 0.018384 | -0.018162 | 0.012798 | 0.007257 | 0.025991 | 0.021277 | 0.023831 | 30.879 | Yes |
| rs17212354 | 8 | 74097990 | C/T | -0.056936 | 0.012416 | 0.048250 | 0.024248 | 0.056857 | 0.022805 | 0.012693 | 0.015747 | -0.003909 | 0.031499 | -0.013571 | 0.029612 | 21.029 | No |
| rs6470764 | 8 | 130725665 | T/C | -0.053513 | 0.010193 | 0.007093 | 0.020210 | 0.000017 | 0.018917 | 0.011009 | 0.012818 | -0.010764 | 0.026251 | 0.002817 | 0.024476 | 27.562 | No |
| rs733254 | 8 | 135638632 | A/C | -0.046067 | 0.009118 | 0.014804 | 0.018248 | 0.024046 | 0.017110 | 0.019808 | 0.011501 | -0.020016 | 0.023622 | -0.022973 | 0.022146 | 25.526 | No |
| rs11144688 | 9 | 78542286 | A/G | -0.064769 | 0.012761 | 0.015153 | 0.024969 | 0.008357 | 0.023520 | -0.009512 | 0.015993 | -0.001358 | 0.032163 | 0.028961 | 0.030210 | 25.761 | No |
| rs2274692 | 9 | 98224360 | G/C | 0.050500 | 0.008903 | 0.012802 | 0.017848 | -0.029045 | 0.016300 | -0.015389 | 0.011429 | 0.033487 | 0.023213 | -0.007746 | 0.021120 | 32.174 | Yes |
| rs7856267 | 9 | 99131139 | C/T | 0.059198 | 0.010707 | -0.025504 | 0.020968 | 0.000653 | 0.019514 | -0.009161 | 0.013641 | 0.026613 | 0.027168 | -0.010253 | 0.025145 | 30.569 | Yes |
| rs12156470 | 9 | 119150166 | G/T | 0.048958 | 0.010494 | -0.072819 | 0.020528 | -0.007287 | 0.019177 | 0.023691 | 0.013391 | -0.050696 | 0.026661 | 0.004140 | 0.024799 | 21.765 | No |
| rs7466269 | 9 | 133464084 | G/A | -0.043940 | 0.008575 | -0.008515 | 0.017133 | 0.030863 | 0.016120 | 0.001591 | 0.010825 | -0.008855 | 0.022182 | 0.008992 | 0.020799 | 26.257 | No |
| rs7092536 | 10 | 81131332 | C/A | -0.043210 | 0.008685 | 0.026210 | 0.017191 | -0.004988 | 0.015697 | 0.003340 | 0.011079 | -0.002455 | 0.022371 | -0.016219 | 0.020369 | 24.753 | No |
| rs10883103 | 10 | 100220280 | G/A | -0.043356 | 0.008957 | 0.053694 | 0.017822 | 0.017831 | 0.016555 | -0.003634 | 0.011475 | 0.000377 | 0.023115 | 0.001344 | 0.021308 | 23.430 | No |
| rs7952436 | 11 | 67024534 | T/C | -0.136669 | 0.014889 | 0.015404 | 0.029136 | 0.036298 | 0.027368 | 0.037712 | 0.018808 | -0.006504 | 0.037944 | -0.023791 | 0.035419 | 84.258 | Yes |
| rs11049681 | 12 | 28661655 | G/A | -0.054792 | 0.008822 | 0.050591 | 0.017538 | -0.024439 | 0.016504 | 0.001896 | 0.011128 | -0.010504 | 0.022686 | 0.002166 | 0.021272 | 38.574 | Yes |
| rs7959830 | 12 | 66347368 | T/G | -0.065009 | 0.008671 | 0.012622 | 0.017417 | -0.001016 | 0.016030 | -0.008689 | 0.011080 | 0.019943 | 0.022602 | -0.002391 | 0.020681 | 56.209 | Yes |
| rs10748128 | 12 | 69827658 | T/G | 0.040045 | 0.008696 | 0.004144 | 0.017185 | -0.010979 | 0.016188 | -0.004684 | 0.010992 | -0.007511 | 0.022269 | 0.010107 | 0.020850 | 21.206 | No |

**Table S448:** Height $\rightarrow$ HDL cholesterol (74 SNPs, 30 at the stricter selection threshold) (continued)

| | | | | Exposure | | | | | | Outcome | | | | | | | |
|---|---|---|---|---|---|---|---|---|---|---|---|---|---|---|---|---|---|
| SNP | Chr | Position (bp) | EA/OA | $\hat{\gamma}_o$ | SE | $\hat{\gamma}_f$ | SE | $\hat{\gamma}_m$ | SE | $\hat{\beta}_o$ | SE | $\hat{\beta}_f$ | SE | $\hat{\beta}_m$ | SE | $F$ | Strict |
| rs2072593 | 12 | 93970026 | C/T | 0.056006 | 0.010114 | 0.004051 | 0.020202 | -0.018777 | 0.018881 | -0.020652 | 0.012804 | 0.023875 | 0.026069 | -0.010217 | 0.024303 | 30.664 | Yes |
| rs12829636 | 12 | 94639322 | G/A | 0.085904 | 0.018137 | -0.078389 | 0.035423 | -0.083420 | 0.033679 | 0.033949 | 0.023135 | 0.016968 | 0.046083 | -0.080685 | 0.043613 | 22.433 | No |
| rs10778161 | 12 | 102367384 | G/A | 0.045063 | 0.009394 | -0.016912 | 0.018761 | -0.019555 | 0.017279 | 0.001592 | 0.012016 | 0.025383 | 0.024565 | -0.019401 | 0.022602 | 23.011 | No |
| rs4942901 | 13 | 50548415 | T/C | 0.055032 | 0.009617 | -0.027043 | 0.019577 | 0.003686 | 0.017854 | -0.000859 | 0.012246 | 0.028045 | 0.025540 | -0.003692 | 0.023208 | 32.745 | Yes |
| rs2295164 | 14 | 92450384 | T/C | -0.047776 | 0.008496 | 0.041482 | 0.016798 | -0.001718 | 0.015497 | -0.010610 | 0.010944 | 0.012112 | 0.022018 | 0.027641 | 0.020117 | 31.622 | Yes |
| rs12592845 | 15 | 48684958 | T/C | -0.067784 | 0.014536 | 0.022943 | 0.028821 | 0.039249 | 0.026937 | -0.012134 | 0.018300 | -0.008542 | 0.037364 | 0.048367 | 0.034731 | 21.745 | No |
| rs35874463 | 15 | 67457698 | G/A | 0.080600 | 0.017213 | 0.001369 | 0.035040 | 0.012272 | 0.033075 | -0.017116 | 0.021615 | 0.008974 | 0.044909 | 0.023394 | 0.042195 | 21.926 | No |
| rs5742915 | 15 | 74336633 | C/T | 0.039501 | 0.008262 | -0.007920 | 0.016312 | -0.002092 | 0.015112 | 0.009899 | 0.010438 | -0.001072 | 0.021021 | -0.017150 | 0.019438 | 22.858 | No |
| rs4842838 | 15 | 84582124 | T/G | 0.056720 | 0.008263 | 0.015479 | 0.016357 | -0.026576 | 0.015346 | -0.001143 | 0.010445 | 0.016777 | 0.021193 | -0.028114 | 0.019825 | 47.119 | Yes |
| rs1516796 | 15 | 89353798 | A/C | 0.039288 | 0.008578 | -0.001272 | 0.016858 | -0.009328 | 0.015517 | 0.014564 | 0.010980 | 0.003249 | 0.021983 | -0.029191 | 0.020126 | 20.977 | No |
| rs28407189 | 15 | 89400680 | G/A | -0.138346 | 0.023735 | 0.047370 | 0.048157 | -0.080222 | 0.045666 | -0.025282 | 0.029955 | -0.023538 | 0.061793 | 0.083195 | 0.058371 | 33.975 | Yes |
| rs12148547 | 15 | 89446301 | A/G | -0.047538 | 0.009420 | 0.054422 | 0.018609 | -0.003463 | 0.017088 | -0.004932 | 0.011974 | 0.015709 | 0.024347 | -0.005577 | 0.022363 | 25.467 | No |
| rs2871865 | 15 | 99194896 | G/C | -0.075896 | 0.012901 | 0.012448 | 0.025747 | 0.012762 | 0.023822 | -0.007811 | 0.016271 | -0.033097 | 0.033150 | 0.042204 | 0.030580 | 34.609 | Yes |
| rs72755233 | 15 | 100692953 | A/G | -0.067792 | 0.012990 | 0.013854 | 0.025788 | -0.057035 | 0.024164 | 0.003377 | 0.016336 | 0.008292 | 0.033268 | -0.010983 | 0.031188 | 27.236 | No |
| rs78008686 | 16 | 71455088 | T/C | 0.096667 | 0.019265 | -0.143425 | 0.037455 | -0.004307 | 0.035298 | -0.084030 | 0.024591 | 0.038472 | 0.048850 | 0.091847 | 0.046066 | 25.178 | No |
| rs542939 | 17 | 27889986 | C/T | 0.046985 | 0.008690 | -0.024395 | 0.017121 | -0.006971 | 0.015956 | 0.000192 | 0.010966 | 0.040463 | 0.022084 | -0.040446 | 0.020511 | 29.233 | No |
| rs7405472 | 17 | 43222942 | C/G | -0.044347 | 0.009106 | 0.002892 | 0.018116 | 0.025140 | 0.016732 | -0.016769 | 0.011672 | 0.004366 | 0.023536 | 0.029299 | 0.021632 | 23.718 | No |
| rs9905385 | 17 | 59498250 | G/A | -0.063253 | 0.009021 | 0.017280 | 0.017817 | 0.008655 | 0.016324 | 0.003701 | 0.011545 | -0.008760 | 0.023426 | 0.004019 | 0.021313 | 49.165 | Yes |
| rs2854201 | 17 | 61947754 | A/G | 0.053546 | 0.009413 | -0.002523 | 0.018641 | -0.004038 | 0.017185 | -0.019536 | 0.012024 | 0.024933 | 0.024096 | 0.014774 | 0.022018 | 32.359 | Yes |
| rs35699973 | 18 | 20726731 | A/G | 0.059643 | 0.010361 | -0.014914 | 0.020965 | 0.038472 | 0.019123 | -0.004091 | 0.013208 | -0.003114 | 0.027211 | -0.014224 | 0.024803 | 33.137 | Yes |
| rs6054427 | 20 | 6635266 | A/G | -0.047730 | 0.008766 | 0.028634 | 0.017591 | -0.028130 | 0.016171 | -0.001154 | 0.011211 | -0.023620 | 0.022842 | 0.031391 | 0.020897 | 29.647 | No |
| rs143384 | 20 | 34025756 | G/A | 0.068549 | 0.008393 | 0.024968 | 0.016895 | 0.015584 | 0.015716 | -0.009581 | 0.010584 | -0.033501 | 0.021775 | 0.032420 | 0.020279 | 66.706 | Yes |
| rs3827339 | 22 | 33113688 | C/A | -0.052710 | 0.011359 | 0.030721 | 0.022258 | 0.022464 | 0.020529 | -0.006349 | 0.014519 | 0.016170 | 0.029112 | 0.000678 | 0.026652 | 21.533 | No |
| rs112004665 | 22 | 43637078 | T/C | -0.068016 | 0.013478 | 0.052076 | 0.026973 | 0.074933 | 0.024873 | -0.018780 | 0.017190 | 0.047499 | 0.035062 | -0.008939 | 0.032254 | 25.467 | No |

**Table S449:** Height $\rightarrow$ Hourly income (74 SNPs, 30 at the stricter selection threshold)

| | | | | Exposure | | | | | | Outcome | | | | | | | |
|---|---|---|---|---|---|---|---|---|---|---|---|---|---|---|---|---|---|
| SNP | Chr | Position (bp) | EA/OA | $\hat{\gamma}_o$ | SE | $\hat{\gamma}_f$ | SE | $\hat{\gamma}_m$ | SE | $\hat{\beta}_o$ | SE | $\hat{\beta}_f$ | SE | $\hat{\beta}_m$ | SE | $F$ | Strict |
| rs721651 | 1 | 41563329 | C/A | -0.060690 | 0.010260 | 0.021075 | 0.020269 | 0.009006 | 0.018653 | 0.000627 | 0.014997 | -0.020434 | 0.027679 | 0.029585 | 0.024923 | 34.990 | Yes |
| rs945748 | 1 | 103483514 | T/C | -0.043491 | 0.008968 | 0.032649 | 0.017922 | 0.007728 | 0.016822 | -0.009318 | 0.013040 | 0.025455 | 0.024260 | -0.006107 | 0.022440 | 23.518 | No |
| rs61806196 | 1 | 119439951 | T/C | -0.108824 | 0.023418 | 0.122363 | 0.044189 | 0.012165 | 0.042512 | -0.028440 | 0.033777 | 0.025337 | 0.059784 | 0.032985 | 0.056811 | 21.595 | No |
| rs60077625 | 1 | 172098794 | A/G | 0.042251 | 0.009131 | 0.001804 | 0.017959 | -0.006785 | 0.016514 | 0.004385 | 0.013433 | 0.033069 | 0.024679 | -0.045017 | 0.022076 | 21.411 | No |
| rs12048049 | 1 | 218597297 | G/C | 0.048280 | 0.009447 | 0.001287 | 0.018748 | -0.017350 | 0.017264 | -0.017907 | 0.013802 | 0.021039 | 0.025655 | 0.002145 | 0.023151 | 26.118 | No |
| rs6720580 | 2 | 25270433 | C/T | 0.048594 | 0.008610 | -0.012745 | 0.017340 | -0.013117 | 0.015801 | 0.018878 | 0.012720 | -0.029979 | 0.023769 | -0.007110 | 0.021094 | 31.854 | Yes |
| rs3791679 | 2 | 56096892 | G/A | -0.072348 | 0.009832 | 0.016294 | 0.019742 | -0.021444 | 0.018310 | -0.012823 | 0.014175 | 0.021922 | 0.026730 | -0.004251 | 0.024322 | 54.146 | Yes |
| rs114707893 | 2 | 97566051 | T/C | -0.136710 | 0.026858 | 0.077278 | 0.052821 | 0.043739 | 0.049385 | -0.038448 | 0.038602 | -0.004628 | 0.070877 | 0.022773 | 0.065163 | 25.909 | No |
| rs921968 | 2 | 219272294 | T/G | 0.041795 | 0.008377 | -0.035530 | 0.016719 | 0.006683 | 0.015546 | 0.002317 | 0.012186 | 0.020554 | 0.022685 | -0.010935 | 0.020674 | 24.893 | No |
| rs55733211 | 2 | 220177603 | A/G | -0.156139 | 0.029340 | 0.085349 | 0.058089 | 0.045943 | 0.054644 | 0.042866 | 0.043263 | -0.004515 | 0.079323 | -0.088599 | 0.073228 | 28.321 | No |
| rs34855814 | 2 | 239795107 | T/C | -0.039908 | 0.008320 | 0.040431 | 0.016253 | 0.024668 | 0.015312 | -0.007236 | 0.012066 | 0.000024 | 0.022108 | 0.012778 | 0.020499 | 23.008 | No |
| rs2012641 | 3 | 37945154 | T/C | 0.054520 | 0.011421 | -0.023254 | 0.022455 | -0.060421 | 0.020938 | -0.008240 | 0.016560 | 0.027641 | 0.030578 | -0.001163 | 0.027929 | 22.788 | No |
| rs2564923 | 3 | 53103262 | G/A | -0.042782 | 0.008706 | 0.009493 | 0.017220 | 0.007710 | 0.015770 | -0.006744 | 0.012781 | -0.000422 | 0.023440 | 0.002440 | 0.020973 | 24.148 | No |
| rs6764764 | 3 | 134331167 | T/C | -0.041979 | 0.008785 | 0.006804 | 0.017523 | 0.036372 | 0.016148 | -0.019638 | 0.012925 | 0.021343 | 0.023942 | 0.011722 | 0.021532 | 22.834 | No |
| rs1344672 | 3 | 141125705 | G/C | 0.059563 | 0.008262 | 0.014313 | 0.016500 | 0.033567 | 0.015636 | -0.016196 | 0.011877 | 0.041858 | 0.022318 | 0.006475 | 0.020843 | 51.974 | Yes |
| rs764129 | 3 | 185547917 | T/C | 0.045099 | 0.008705 | -0.031237 | 0.017467 | -0.001044 | 0.015884 | 0.024927 | 0.012949 | -0.025389 | 0.023942 | -0.025540 | 0.021217 | 26.841 | No |
| rs13103931 | 4 | 17892400 | G/T | -0.073771 | 0.012267 | -0.018240 | 0.024278 | -0.002452 | 0.022291 | 0.002547 | 0.018009 | -0.052748 | 0.033065 | 0.017998 | 0.029825 | 36.166 | Yes |
| rs17720753 | 4 | 145578667 | C/T | 0.053938 | 0.008346 | -0.001731 | 0.016435 | 0.000215 | 0.015435 | 0.003485 | 0.012099 | -0.002138 | 0.022342 | 0.006658 | 0.020634 | 41.767 | Yes |
| rs35568075 | 4 | 172998242 | G/A | -0.040303 | 0.008647 | 0.017321 | 0.017268 | 0.055976 | 0.015902 | 0.006814 | 0.012728 | -0.011856 | 0.023637 | -0.009821 | 0.021249 | 21.724 | No |
| rs3846512 | 5 | 55022038 | C/T | -0.045433 | 0.008757 | 0.016547 | 0.017284 | 0.009777 | 0.015852 | -0.007714 | 0.012830 | 0.006332 | 0.023694 | -0.005614 | 0.021256 | 26.917 | No |
| rs4916664 | 5 | 88306561 | T/C | -0.043319 | 0.008566 | 0.013542 | 0.016923 | 0.014648 | 0.015502 | 0.008422 | 0.012592 | -0.009662 | 0.023228 | 0.002497 | 0.020721 | 25.574 | No |
| rs74528835 | 5 | 122028219 | G/A | -0.097937 | 0.021368 | 0.043307 | 0.042596 | 0.118188 | 0.041032 | -0.038354 | 0.030502 | 0.014185 | 0.057884 | 0.062548 | 0.054059 | 21.007 | No |
| rs56083751 | 5 | 131664638 | A/T | 0.039877 | 0.008583 | -0.001561 | 0.016903 | -0.003583 | 0.015535 | -0.000292 | 0.012718 | 0.011616 | 0.023198 | -0.011484 | 0.020698 | 21.586 | No |
| rs888678 | 5 | 134409321 | A/G | -0.039791 | 0.008438 | 0.025467 | 0.016690 | 0.008320 | 0.015667 | -0.022934 | 0.012226 | 0.027460 | 0.022629 | 0.016341 | 0.020834 | 22.238 | No |
| rs12198986 | 6 | 7720059 | A/G | 0.050642 | 0.008236 | -0.015788 | 0.016384 | 0.010015 | 0.015301 | 0.008446 | 0.011964 | 0.000643 | 0.022202 | -0.015260 | 0.020358 | 37.808 | Yes |

**Table S449:** Height $\rightarrow$ Hourly income (74 SNPs, 30 at the stricter selection threshold) (continued)

| | | | | Exposure | | | | | | Outcome | | | | | | | |
|---|---|---|---|---|---|---|---|---|---|---|---|---|---|---|---|---|---|
| SNP | Chr | Position (bp) | EA/OA | $\hat{\gamma}_o$ | SE | $\hat{\gamma}_f$ | SE | $\hat{\gamma}_m$ | SE | $\hat{\beta}_o$ | SE | $\hat{\beta}_f$ | SE | $\hat{\beta}_m$ | SE | $F$ | Strict |
| rs41271299 | 6 | 19839415 | T/C | 0.118654 | 0.018661 | 0.001657 | 0.036630 | 0.023292 | 0.034846 | -0.013415 | 0.027218 | -0.057083 | 0.049600 | 0.078710 | 0.046563 | 40.429 | Yes |
| rs7766641 | 6 | 26184102 | A/G | -0.060900 | 0.009435 | -0.030328 | 0.018715 | 0.025731 | 0.017390 | 0.007322 | 0.013686 | 0.011180 | 0.025314 | 0.000710 | 0.023106 | 41.663 | Yes |
| rs2736171 | 6 | 31595487 | G/A | -0.044327 | 0.008623 | 0.034145 | 0.017312 | -0.026108 | 0.016122 | -0.007830 | 0.012593 | 0.000603 | 0.023635 | 0.000435 | 0.021568 | 26.425 | No |
| rs34942621 | 6 | 33646861 | T/C | -0.064512 | 0.012255 | 0.038371 | 0.024579 | 0.055010 | 0.022921 | 0.000120 | 0.017696 | -0.001186 | 0.033475 | 0.001684 | 0.030580 | 27.711 | No |
| rs2797964 | 6 | 34185755 | T/C | -0.092294 | 0.014724 | 0.031515 | 0.029688 | -0.030223 | 0.027123 | 0.007456 | 0.021365 | 0.081174 | 0.040232 | -0.096134 | 0.036018 | 39.291 | Yes |
| rs9401883 | 6 | 126797111 | G/A | 0.040676 | 0.008526 | -0.012483 | 0.017064 | 0.030332 | 0.015634 | 0.011252 | 0.012614 | -0.004404 | 0.023471 | 0.006203 | 0.020999 | 22.761 | No |
| rs6570507 | 6 | 142679572 | A/G | -0.051327 | 0.009060 | -0.051904 | 0.017839 | 0.035117 | 0.016768 | 0.010736 | 0.013163 | 0.022893 | 0.024228 | -0.043503 | 0.022398 | 32.095 | Yes |
| rs798497 | 7 | 2795957 | G/A | -0.050050 | 0.008864 | -0.022422 | 0.017634 | -0.003661 | 0.016585 | 0.012795 | 0.012920 | -0.019741 | 0.023870 | -0.005785 | 0.022041 | 31.882 | Yes |
| rs520161 | 7 | 28210660 | C/T | -0.051040 | 0.009084 | 0.008804 | 0.018014 | -0.009387 | 0.016961 | 0.022727 | 0.013045 | -0.059996 | 0.024425 | 0.017486 | 0.022543 | 31.569 | Yes |
| rs42041 | 7 | 92246744 | G/C | 0.068559 | 0.009616 | -0.010878 | 0.018930 | 0.004470 | 0.017741 | 0.016270 | 0.013910 | 0.017154 | 0.025631 | -0.051916 | 0.023623 | 50.832 | Yes |
| rs12056672 | 8 | 57177012 | A/G | 0.055769 | 0.010036 | -0.027666 | 0.019981 | 0.011443 | 0.018384 | -0.011680 | 0.014785 | 0.031781 | 0.027315 | -0.000624 | 0.024620 | 30.879 | Yes |
| rs17212354 | 8 | 74097990 | C/T | -0.056936 | 0.012416 | 0.048250 | 0.024248 | 0.056857 | 0.022805 | -0.020680 | 0.018097 | -0.001102 | 0.033170 | 0.052815 | 0.030543 | 21.029 | No |
| rs6470764 | 8 | 130725665 | T/C | -0.053513 | 0.010193 | 0.007093 | 0.020210 | 0.000017 | 0.018917 | -0.029865 | 0.014793 | 0.059530 | 0.027437 | -0.015730 | 0.025198 | 27.562 | No |
| rs733254 | 8 | 135638632 | A/C | -0.046067 | 0.009118 | 0.014804 | 0.018248 | 0.024046 | 0.017110 | 0.004457 | 0.013204 | 0.014798 | 0.024609 | -0.016425 | 0.022751 | 25.526 | No |
| rs11144688 | 9 | 78542286 | A/G | -0.064769 | 0.012761 | 0.015153 | 0.024969 | 0.008357 | 0.023520 | -0.015562 | 0.018383 | -0.002530 | 0.033794 | 0.020515 | 0.031318 | 25.761 | No |
| rs2274692 | 9 | 98224360 | G/C | 0.050500 | 0.008903 | 0.012802 | 0.017848 | -0.029045 | 0.016300 | 0.029003 | 0.013133 | -0.029022 | 0.024460 | -0.022349 | 0.021764 | 32.174 | Yes |
| rs7856267 | 9 | 99131139 | C/T | 0.059198 | 0.010707 | -0.025504 | 0.020968 | 0.000653 | 0.019514 | 0.007643 | 0.015612 | 0.038037 | 0.028611 | -0.028349 | 0.026111 | 30.569 | Yes |
| rs12156470 | 9 | 119150166 | G/T | 0.048958 | 0.010494 | -0.072819 | 0.020528 | -0.007287 | 0.019177 | -0.001108 | 0.015476 | 0.028728 | 0.028189 | -0.010371 | 0.025787 | 21.765 | No |
| rs7466269 | 9 | 133464084 | G/A | -0.043940 | 0.008575 | -0.008515 | 0.017133 | 0.030863 | 0.016120 | 0.000422 | 0.012442 | -0.013162 | 0.023133 | 0.004269 | 0.021340 | 26.257 | No |
| rs7092536 | 10 | 81131332 | C/A | -0.043210 | 0.008685 | 0.026210 | 0.017191 | -0.004988 | 0.015697 | -0.004312 | 0.012805 | -0.015684 | 0.023511 | 0.016717 | 0.020933 | 24.753 | No |
| rs10883103 | 10 | 100220280 | G/A | -0.043356 | 0.008957 | 0.053694 | 0.017822 | 0.017831 | 0.016555 | -0.010463 | 0.013129 | 0.048578 | 0.024293 | -0.031043 | 0.022048 | 23.430 | No |
| rs7952436 | 11 | 67024534 | T/C | -0.136669 | 0.014889 | 0.015404 | 0.029136 | 0.036298 | 0.027368 | 0.008656 | 0.021753 | -0.054374 | 0.039698 | 0.039920 | 0.036617 | 84.258 | Yes |
| rs11049681 | 12 | 28661655 | G/A | -0.054792 | 0.008822 | 0.050591 | 0.017538 | -0.024439 | 0.016504 | 0.020547 | 0.012785 | -0.043132 | 0.023669 | 0.001993 | 0.021894 | 38.574 | Yes |
| rs7959830 | 12 | 66347368 | T/G | -0.065009 | 0.008671 | 0.012622 | 0.017417 | -0.001016 | 0.016030 | -0.010000 | 0.012782 | -0.021013 | 0.023782 | 0.025635 | 0.021368 | 56.209 | Yes |
| rs10748128 | 12 | 69827658 | T/G | 0.040045 | 0.008696 | 0.004144 | 0.017185 | -0.010979 | 0.016188 | -0.006925 | 0.012629 | -0.003748 | 0.023379 | 0.019866 | 0.021655 | 21.206 | No |

**Table S449:** Height $\rightarrow$ Hourly income (74 SNPs, 30 at the stricter selection threshold) (continued)

| | | | | Exposure | | | | | | Outcome | | | | | | | |
|---|---|---|---|---|---|---|---|---|---|---|---|---|---|---|---|---|---|
| SNP | Chr | Position (bp) | EA/OA | $\hat{\gamma}_o$ | SE | $\hat{\gamma}_f$ | SE | $\hat{\gamma}_m$ | SE | $\hat{\beta}_o$ | SE | $\hat{\beta}_f$ | SE | $\hat{\beta}_m$ | SE | $F$ | Strict |
| rs2072593 | 12 | 93970026 | C/T | 0.056006 | 0.010114 | 0.004051 | 0.020202 | -0.018777 | 0.018881 | -0.015195 | 0.014589 | 0.021565 | 0.027314 | 0.005778 | 0.025044 | 30.664 | Yes |
| rs12829636 | 12 | 94639322 | G/A | 0.085904 | 0.018137 | -0.078389 | 0.035423 | -0.083420 | 0.033679 | 0.030710 | 0.026588 | -0.016080 | 0.048049 | -0.046892 | 0.044783 | 22.433 | No |
| rs10778161 | 12 | 102367384 | G/A | 0.045063 | 0.009394 | -0.016912 | 0.018761 | -0.019555 | 0.017279 | -0.002881 | 0.013908 | -0.016592 | 0.025882 | 0.014202 | 0.023217 | 23.011 | No |
| rs4942901 | 13 | 50548415 | T/C | 0.055032 | 0.009617 | -0.027043 | 0.019577 | 0.003686 | 0.017854 | -0.009724 | 0.014071 | -0.001922 | 0.026700 | 0.039767 | 0.023829 | 32.745 | Yes |
| rs2295164 | 14 | 92450384 | T/C | -0.047776 | 0.008496 | 0.041482 | 0.016798 | -0.001718 | 0.015497 | -0.004976 | 0.012631 | 0.004018 | 0.023175 | -0.011716 | 0.020774 | 31.622 | Yes |
| rs12592845 | 15 | 48684958 | T/C | -0.067784 | 0.014536 | 0.022943 | 0.028821 | 0.039249 | 0.026937 | -0.055012 | 0.021104 | -0.002979 | 0.038956 | 0.108222 | 0.035630 | 21.745 | No |
| rs35874463 | 15 | 67457698 | G/A | 0.080600 | 0.017213 | 0.001369 | 0.035040 | 0.012272 | 0.033075 | -0.035693 | 0.024760 | 0.074786 | 0.046759 | -0.012551 | 0.043636 | 21.926 | No |
| rs5742915 | 15 | 74336633 | C/T | 0.039501 | 0.008262 | -0.007920 | 0.016312 | -0.002092 | 0.015112 | -0.000526 | 0.012024 | 0.017334 | 0.022131 | -0.012067 | 0.020148 | 22.858 | No |
| rs4842838 | 15 | 84582124 | T/G | 0.056720 | 0.008263 | 0.015479 | 0.016357 | -0.026576 | 0.015346 | 0.011941 | 0.012015 | -0.016074 | 0.022236 | -0.005605 | 0.020527 | 47.119 | Yes |
| rs1516796 | 15 | 89353798 | A/C | 0.039288 | 0.008578 | -0.001272 | 0.016858 | -0.009328 | 0.015517 | -0.020152 | 0.012680 | 0.002220 | 0.023180 | 0.038800 | 0.020798 | 20.977 | No |
| rs28407189 | 15 | 89400680 | G/A | -0.138346 | 0.023735 | 0.047370 | 0.048157 | -0.080222 | 0.045666 | 0.031881 | 0.034202 | -0.033887 | 0.064890 | -0.022263 | 0.060368 | 33.975 | Yes |
| rs12148547 | 15 | 89446301 | A/G | -0.047538 | 0.009420 | 0.054422 | 0.018609 | -0.003463 | 0.017088 | -0.007392 | 0.013782 | 0.009076 | 0.025454 | 0.005197 | 0.022865 | 25.467 | No |
| rs2871865 | 15 | 99194896 | G/C | -0.075896 | 0.012901 | 0.012448 | 0.025747 | 0.012762 | 0.023822 | 0.000348 | 0.018817 | 0.011066 | 0.034904 | -0.036946 | 0.031696 | 34.609 | Yes |
| rs72755233 | 15 | 100692953 | A/G | -0.067792 | 0.012990 | 0.013854 | 0.025788 | -0.057035 | 0.024164 | -0.004061 | 0.018648 | 0.013357 | 0.034713 | -0.001869 | 0.032116 | 27.236 | No |
| rs78008686 | 16 | 71455088 | T/C | 0.096667 | 0.019265 | -0.143425 | 0.037455 | -0.004307 | 0.035298 | 0.011492 | 0.027908 | -0.005280 | 0.050777 | -0.041892 | 0.047301 | 25.178 | No |
| rs542939 | 17 | 27889986 | C/T | 0.046985 | 0.008690 | -0.024395 | 0.017121 | -0.006971 | 0.015956 | 0.016325 | 0.012579 | -0.026426 | 0.023216 | -0.004492 | 0.021194 | 29.233 | No |
| rs7405472 | 17 | 43222942 | C/G | -0.044347 | 0.009106 | 0.002892 | 0.018116 | 0.025140 | 0.016732 | -0.030490 | 0.013357 | 0.039210 | 0.024800 | 0.017640 | 0.022373 | 23.718 | No |
| rs9905385 | 17 | 59498250 | G/A | -0.063253 | 0.009021 | 0.017280 | 0.017817 | 0.008655 | 0.016324 | 0.001222 | 0.013268 | -0.020196 | 0.024408 | 0.017372 | 0.021833 | 49.165 | Yes |
| rs2854201 | 17 | 61947754 | A/G | 0.053546 | 0.009413 | -0.002523 | 0.018641 | -0.004038 | 0.017185 | 0.007286 | 0.013686 | -0.053288 | 0.025295 | 0.041914 | 0.022748 | 32.359 | Yes |
| rs35699973 | 18 | 20726731 | A/G | 0.059643 | 0.010361 | -0.014914 | 0.020965 | 0.038472 | 0.019123 | -0.007819 | 0.015154 | 0.028255 | 0.028494 | -0.012339 | 0.025494 | 33.137 | Yes |
| rs6054427 | 20 | 6635266 | A/G | -0.047730 | 0.008766 | 0.028634 | 0.017591 | -0.028130 | 0.016171 | -0.004708 | 0.012998 | 0.027103 | 0.024035 | -0.017058 | 0.021571 | 29.647 | No |
| rs143384 | 20 | 34025756 | G/A | 0.068549 | 0.008393 | 0.024968 | 0.016895 | 0.015584 | 0.015716 | 0.004540 | 0.012132 | -0.004468 | 0.022858 | 0.022144 | 0.020947 | 66.706 | Yes |
| rs3827339 | 22 | 33113688 | C/A | -0.052710 | 0.011359 | 0.030721 | 0.022258 | 0.022464 | 0.020529 | 0.000379 | 0.016584 | 0.004744 | 0.030391 | -0.005761 | 0.027475 | 21.533 | No |
| rs112004665 | 22 | 43637078 | T/C | -0.068016 | 0.013478 | 0.052076 | 0.026973 | 0.074933 | 0.024873 | -0.004086 | 0.019698 | 0.071995 | 0.036668 | -0.053754 | 0.033211 | 25.467 | No |

**Table S450:** Height $\rightarrow$ Household income (74 SNPs, 30 at the stricter selection threshold)

| | | | | Exposure | | | | | | Outcome | | | | | | | |
|---|---|---|---|---|---|---|---|---|---|---|---|---|---|---|---|---|---|
| SNP | Chr | Position (bp) | EA/OA | $\hat{\gamma}_o$ | SE | $\hat{\gamma}_f$ | SE | $\hat{\gamma}_m$ | SE | $\hat{\beta}_o$ | SE | $\hat{\beta}_f$ | SE | $\hat{\beta}_m$ | SE | $F$ | Strict |
| rs721651 | 1 | 41563329 | C/A | -0.060690 | 0.010260 | 0.021075 | 0.020269 | 0.009006 | 0.018653 | -0.002320 | 0.012184 | -0.017889 | 0.024139 | 0.015070 | 0.022052 | 34.990 | Yes |
| rs945748 | 1 | 103483514 | T/C | -0.043491 | 0.008968 | 0.032649 | 0.017922 | 0.007728 | 0.016822 | -0.001734 | 0.010617 | 0.006245 | 0.021111 | -0.013731 | 0.019686 | 23.518 | No |
| rs61806196 | 1 | 119439951 | T/C | -0.108824 | 0.023418 | 0.122363 | 0.044189 | 0.012165 | 0.042512 | -0.048673 | 0.027690 | 0.032590 | 0.052091 | 0.064200 | 0.050297 | 21.595 | No |
| rs60077625 | 1 | 172098794 | A/G | 0.042251 | 0.009131 | 0.001804 | 0.017959 | -0.006785 | 0.016514 | -0.006768 | 0.010926 | -0.002988 | 0.021416 | 0.003949 | 0.019429 | 21.411 | No |
| rs12048049 | 1 | 218597297 | G/C | 0.048280 | 0.009447 | 0.001287 | 0.018748 | -0.017350 | 0.017264 | 0.005414 | 0.011258 | -0.030574 | 0.022291 | 0.013180 | 0.020323 | 26.118 | No |
| rs6720580 | 2 | 25270433 | C/T | 0.048594 | 0.008610 | -0.012745 | 0.017340 | -0.013117 | 0.015801 | 0.008528 | 0.010360 | 0.003274 | 0.020565 | -0.014218 | 0.018532 | 31.854 | Yes |
| rs3791679 | 2 | 56096892 | G/A | -0.072348 | 0.009832 | 0.016294 | 0.019742 | -0.021444 | 0.018310 | 0.016957 | 0.011576 | -0.009190 | 0.023330 | -0.023409 | 0.021488 | 54.146 | Yes |
| rs114707893 | 2 | 97566051 | T/C | -0.136710 | 0.026858 | 0.077278 | 0.052821 | 0.043739 | 0.049385 | -0.054966 | 0.031568 | 0.051171 | 0.061618 | 0.025916 | 0.057167 | 25.909 | No |
| rs921968 | 2 | 219272294 | T/G | 0.041795 | 0.008377 | -0.035530 | 0.016719 | 0.006683 | 0.015546 | -0.000389 | 0.009911 | 0.001159 | 0.019779 | 0.002860 | 0.018225 | 24.893 | No |
| rs55733211 | 2 | 220177603 | A/G | -0.156139 | 0.029340 | 0.085349 | 0.058089 | 0.045943 | 0.054644 | -0.008667 | 0.035373 | 0.103089 | 0.069221 | -0.114075 | 0.064045 | 28.321 | No |
| rs34855814 | 2 | 239795107 | T/C | -0.039908 | 0.008320 | 0.040431 | 0.016253 | 0.024668 | 0.015312 | -0.008982 | 0.009852 | -0.002536 | 0.019220 | 0.017488 | 0.017978 | 23.008 | No |
| rs2012641 | 3 | 37945154 | T/C | 0.054520 | 0.011421 | -0.023254 | 0.022455 | -0.060421 | 0.020938 | -0.002638 | 0.013529 | 0.040065 | 0.026711 | -0.021606 | 0.024599 | 22.788 | No |
| rs2564923 | 3 | 53103262 | G/A | -0.042782 | 0.008706 | 0.009493 | 0.017220 | 0.007710 | 0.015770 | 0.001361 | 0.010395 | -0.003186 | 0.020476 | -0.007931 | 0.018558 | 24.148 | No |
| rs6764764 | 3 | 134331167 | T/C | -0.041979 | 0.008785 | 0.006804 | 0.017523 | 0.036372 | 0.016148 | -0.009001 | 0.010492 | -0.003979 | 0.020910 | 0.013617 | 0.019111 | 22.834 | No |
| rs1344672 | 3 | 141125705 | G/C | 0.059563 | 0.008262 | 0.014313 | 0.016500 | 0.033567 | 0.015636 | -0.017592 | 0.009722 | 0.045268 | 0.019439 | 0.006691 | 0.018281 | 51.974 | Yes |
| rs764129 | 3 | 185547917 | T/C | 0.045099 | 0.008705 | -0.031237 | 0.017467 | -0.001044 | 0.015884 | 0.006863 | 0.010494 | 0.016210 | 0.020868 | -0.030764 | 0.018786 | 26.841 | No |
| rs13103931 | 4 | 17892400 | G/T | -0.073771 | 0.012267 | -0.018240 | 0.024278 | -0.002452 | 0.022291 | -0.019433 | 0.014595 | 0.052828 | 0.028691 | -0.050771 | 0.026187 | 36.166 | Yes |
| rs17720753 | 4 | 145578667 | C/T | 0.053938 | 0.008346 | -0.001731 | 0.016435 | 0.000215 | 0.015435 | 0.014676 | 0.009828 | -0.019335 | 0.019513 | -0.000073 | 0.018210 | 41.767 | Yes |
| rs35568075 | 4 | 172998242 | G/A | -0.040303 | 0.008647 | 0.017321 | 0.017268 | 0.055976 | 0.015902 | -0.004418 | 0.010373 | 0.005019 | 0.020567 | 0.001323 | 0.018772 | 21.724 | No |
| rs3846512 | 5 | 55022038 | C/T | -0.045433 | 0.008757 | 0.016547 | 0.017284 | 0.009777 | 0.015852 | -0.009260 | 0.010481 | -0.001117 | 0.020611 | 0.006664 | 0.018698 | 26.917 | No |
| rs4916664 | 5 | 88306561 | T/C | -0.043319 | 0.008566 | 0.013542 | 0.016923 | 0.014648 | 0.015502 | -0.009415 | 0.010229 | -0.010850 | 0.020166 | 0.033487 | 0.018244 | 25.574 | No |
| rs74528835 | 5 | 122028219 | G/A | -0.097937 | 0.021368 | 0.043307 | 0.042596 | 0.118188 | 0.041032 | -0.077191 | 0.025317 | 0.062689 | 0.051049 | 0.078772 | 0.048472 | 21.007 | No |
| rs56083751 | 5 | 131664638 | A/T | 0.039877 | 0.008583 | -0.001561 | 0.016903 | -0.003583 | 0.015535 | -0.006613 | 0.010289 | -0.001854 | 0.020069 | 0.014244 | 0.018180 | 21.586 | No |
| rs888678 | 5 | 134409321 | A/G | -0.039791 | 0.008438 | 0.025467 | 0.016690 | 0.008320 | 0.015667 | -0.007852 | 0.009946 | 0.008508 | 0.019691 | 0.003960 | 0.018346 | 22.238 | No |
| rs12198986 | 6 | 7720059 | A/G | 0.050642 | 0.008236 | -0.015788 | 0.016384 | 0.010015 | 0.015301 | -0.022141 | 0.009709 | 0.026033 | 0.019312 | 0.029204 | 0.017932 | 37.808 | Yes |

**Table S450:** Height → Household income (74 SNPs, 30 at the stricter selection threshold) (continued)

| | | | | Exposure | | | | | | Outcome | | | | | | | |
|---|---|---|---|---|---|---|---|---|---|---|---|---|---|---|---|---|---|
| SNP | Chr | Position (bp) | EA/OA | $\hat{\gamma}_o$ | SE | $\hat{\gamma}_f$ | SE | $\hat{\gamma}_m$ | SE | $\hat{\beta}_o$ | SE | $\hat{\beta}_f$ | SE | $\hat{\beta}_m$ | SE | $F$ | Strict |
| rs41271299 | 6 | 19839415 | T/C | 0.118654 | 0.018661 | 0.001657 | 0.036630 | 0.023292 | 0.034846 | 0.013828 | 0.021869 | -0.021750 | 0.043032 | -0.002679 | 0.040307 | 40.429 | Yes |
| rs7766641 | 6 | 26184102 | A/G | -0.060900 | 0.009435 | -0.030328 | 0.018715 | 0.025731 | 0.017390 | -0.003181 | 0.011144 | -0.018039 | 0.022108 | 0.036205 | 0.020501 | 41.663 | Yes |
| rs2736171 | 6 | 31595487 | G/A | -0.044327 | 0.008623 | 0.034145 | 0.017312 | -0.026108 | 0.016122 | 0.005570 | 0.010228 | -0.011327 | 0.020584 | -0.022130 | 0.019052 | 26.425 | No |
| rs34942621 | 6 | 33646861 | T/C | -0.064512 | 0.012255 | 0.038371 | 0.024579 | 0.055010 | 0.022921 | -0.021983 | 0.014438 | 0.037168 | 0.029065 | 0.004608 | 0.026849 | 27.711 | No |
| rs2797964 | 6 | 34185755 | T/C | -0.092294 | 0.014724 | 0.031515 | 0.029688 | -0.030223 | 0.027123 | -0.045581 | 0.017340 | 0.141375 | 0.034825 | -0.050752 | 0.031668 | 39.291 | Yes |
| rs9401883 | 6 | 126797111 | G/A | 0.040676 | 0.008526 | -0.012483 | 0.017064 | 0.030332 | 0.015634 | 0.023078 | 0.010227 | -0.006683 | 0.020401 | -0.016843 | 0.018493 | 22.761 | No |
| rs6570507 | 6 | 142679572 | A/G | -0.051327 | 0.009060 | -0.051904 | 0.017839 | 0.035117 | 0.016768 | -0.001301 | 0.010670 | 0.055733 | 0.021033 | -0.065057 | 0.019655 | 32.095 | Yes |
| rs798497 | 7 | 2795957 | G/A | -0.050050 | 0.008864 | -0.022422 | 0.017634 | -0.003661 | 0.016585 | -0.010817 | 0.010511 | -0.006123 | 0.020857 | 0.027191 | 0.019461 | 31.882 | Yes |
| rs520161 | 7 | 28210660 | C/T | -0.051040 | 0.009084 | 0.008804 | 0.018014 | -0.009387 | 0.016961 | -0.009953 | 0.010687 | -0.004668 | 0.021335 | 0.022760 | 0.019880 | 31.569 | Yes |
| rs42041 | 7 | 92246744 | G/C | 0.068559 | 0.009616 | -0.010878 | 0.018930 | 0.004470 | 0.017741 | -0.014990 | 0.011355 | 0.044857 | 0.022425 | -0.025692 | 0.020839 | 50.832 | Yes |
| rs12056672 | 8 | 57177012 | A/G | 0.055769 | 0.010036 | -0.027666 | 0.019981 | 0.011443 | 0.018384 | -0.001057 | 0.011946 | 0.001456 | 0.023753 | 0.014020 | 0.021698 | 30.879 | Yes |
| rs17212354 | 8 | 74097990 | C/T | -0.056936 | 0.012416 | 0.048250 | 0.024248 | 0.056857 | 0.022805 | -0.002669 | 0.014758 | 0.005260 | 0.028879 | 0.007907 | 0.026942 | 21.029 | No |
| rs6470764 | 8 | 130725665 | T/C | -0.053513 | 0.010193 | 0.007093 | 0.020210 | 0.000017 | 0.018917 | -0.006967 | 0.012013 | 0.027694 | 0.023934 | -0.022244 | 0.022280 | 27.562 | No |
| rs733254 | 8 | 135638632 | A/C | -0.046067 | 0.009118 | 0.014804 | 0.018248 | 0.024046 | 0.017110 | 0.007415 | 0.010764 | -0.015278 | 0.021638 | 0.011248 | 0.020180 | 25.526 | No |
| rs11144688 | 9 | 78542286 | A/G | -0.064769 | 0.012761 | 0.015153 | 0.024969 | 0.008357 | 0.023520 | -0.023653 | 0.014959 | 0.002976 | 0.029377 | 0.031039 | 0.027558 | 25.761 | No |
| rs2274692 | 9 | 98224360 | G/C | 0.050500 | 0.008903 | 0.012802 | 0.017848 | -0.029045 | 0.016300 | -0.004135 | 0.010659 | 0.005599 | 0.021212 | 0.008912 | 0.019189 | 32.174 | Yes |
| rs7856267 | 9 | 99131139 | C/T | 0.059198 | 0.010707 | -0.025504 | 0.020968 | 0.000653 | 0.019514 | 0.017722 | 0.012725 | 0.000555 | 0.024848 | -0.012630 | 0.022939 | 30.569 | Yes |
| rs12156470 | 9 | 119150166 | G/T | 0.048958 | 0.010494 | -0.072819 | 0.020528 | -0.007287 | 0.019177 | -0.004366 | 0.012533 | -0.017714 | 0.024419 | 0.033026 | 0.022511 | 21.765 | No |
| rs7466269 | 9 | 133464084 | G/A | -0.043940 | 0.008575 | -0.008515 | 0.017133 | 0.030863 | 0.016120 | -0.006659 | 0.010117 | -0.032050 | 0.020243 | 0.042002 | 0.018891 | 26.257 | No |
| rs7092536 | 10 | 81131332 | C/A | -0.043210 | 0.008685 | 0.026210 | 0.017191 | -0.004988 | 0.015697 | 0.000467 | 0.010385 | -0.012481 | 0.020414 | 0.007277 | 0.018494 | 24.753 | No |
| rs10883103 | 10 | 100220280 | G/A | -0.043356 | 0.008957 | 0.053694 | 0.017822 | 0.017831 | 0.016555 | -0.000119 | 0.010707 | 0.035063 | 0.021231 | -0.040801 | 0.019486 | 23.430 | No |
| rs7952436 | 11 | 67024534 | T/C | -0.136669 | 0.014889 | 0.015404 | 0.029136 | 0.036298 | 0.027368 | 0.019399 | 0.017576 | -0.036371 | 0.034664 | -0.016818 | 0.032460 | 84.258 | Yes |
| rs11049681 | 12 | 28661655 | G/A | -0.054792 | 0.008822 | 0.050591 | 0.017538 | -0.024439 | 0.016504 | 0.016415 | 0.010394 | -0.030310 | 0.020659 | 0.002304 | 0.019302 | 38.574 | Yes |
| rs7959830 | 12 | 66347368 | T/G | -0.065009 | 0.008671 | 0.012622 | 0.017417 | -0.001016 | 0.016030 | 0.015168 | 0.010367 | -0.034564 | 0.020654 | -0.004527 | 0.018809 | 56.209 | Yes |
| rs10748128 | 12 | 69827658 | T/G | 0.040045 | 0.008696 | 0.004144 | 0.017185 | -0.010979 | 0.016188 | 0.000266 | 0.010269 | -0.020950 | 0.020408 | 0.027088 | 0.019081 | 21.206 | No |

**Table S450:** Height $\rightarrow$ Household income (74 SNPs, 30 at the stricter selection threshold) (continued)

| | | | | Exposure | | | | | | Outcome | | | | | | | |
|---|---|---|---|---|---|---|---|---|---|---|---|---|---|---|---|---|---|
| SNP | Chr | Position (bp) | EA/OA | $\hat{\gamma}_o$ | SE | $\hat{\gamma}_f$ | SE | $\hat{\gamma}_m$ | SE | $\hat{\beta}_o$ | SE | $\hat{\beta}_f$ | SE | $\hat{\beta}_m$ | SE | $F$ | Strict |
| rs2072593 | 12 | 93970026 | C/T | 0.056006 | 0.010114 | 0.004051 | 0.020202 | -0.018777 | 0.018881 | -0.029056 | 0.011949 | 0.049809 | 0.023756 | 0.003725 | 0.022096 | 30.664 | Yes |
| rs12829636 | 12 | 94639322 | G/A | 0.085904 | 0.018137 | -0.078389 | 0.035423 | -0.083420 | 0.033679 | 0.048478 | 0.021483 | -0.099498 | 0.042166 | 0.002335 | 0.039555 | 22.433 | No |
| rs10778161 | 12 | 102367384 | G/A | 0.045063 | 0.009394 | -0.016912 | 0.018761 | -0.019555 | 0.017279 | 0.007797 | 0.011238 | -0.011217 | 0.022354 | -0.000364 | 0.020375 | 23.011 | No |
| rs4942901 | 13 | 50548415 | T/C | 0.055032 | 0.009617 | -0.027043 | 0.019577 | 0.003686 | 0.017854 | -0.019926 | 0.011477 | 0.035390 | 0.023212 | 0.016674 | 0.020967 | 32.745 | Yes |
| rs2295164 | 14 | 92450384 | T/C | -0.047776 | 0.008496 | 0.041482 | 0.016798 | -0.001718 | 0.015497 | -0.022867 | 0.010225 | 0.026467 | 0.020030 | 0.004242 | 0.018216 | 31.622 | Yes |
| rs12592845 | 15 | 48684958 | T/C | -0.067784 | 0.014536 | 0.022943 | 0.028821 | 0.039249 | 0.026937 | -0.024497 | 0.017120 | -0.002625 | 0.033984 | 0.041951 | 0.031306 | 21.745 | No |
| rs35874463 | 15 | 67457698 | G/A | 0.080600 | 0.017213 | 0.001369 | 0.035040 | 0.012272 | 0.033075 | -0.022096 | 0.020254 | 0.020560 | 0.041227 | 0.038038 | 0.038703 | 21.926 | No |
| rs5742915 | 15 | 74336633 | C/T | 0.039501 | 0.008262 | -0.007920 | 0.016312 | -0.002092 | 0.015112 | 0.019910 | 0.009770 | 0.006960 | 0.019251 | -0.044212 | 0.017708 | 22.858 | No |
| rs4842838 | 15 | 84582124 | T/G | 0.056720 | 0.008263 | 0.015479 | 0.016357 | -0.026576 | 0.015346 | 0.000824 | 0.009779 | -0.004929 | 0.019349 | 0.004506 | 0.018030 | 47.119 | Yes |
| rs1516796 | 15 | 89353798 | A/C | 0.039288 | 0.008578 | -0.001272 | 0.016858 | -0.009328 | 0.015517 | -0.002132 | 0.010280 | 0.008778 | 0.020100 | -0.004606 | 0.018321 | 20.977 | No |
| rs28407189 | 15 | 89400680 | G/A | -0.138346 | 0.023735 | 0.047370 | 0.048157 | -0.080222 | 0.045666 | -0.029327 | 0.027980 | 0.043545 | 0.056697 | 0.019535 | 0.053281 | 33.975 | Yes |
| rs12148547 | 15 | 89446301 | A/G | -0.047538 | 0.009420 | 0.054422 | 0.018609 | -0.003463 | 0.017088 | 0.004393 | 0.011235 | 0.005148 | 0.022155 | -0.019607 | 0.020202 | 25.467 | No |
| rs2871865 | 15 | 99194896 | G/C | -0.075896 | 0.012901 | 0.012448 | 0.025747 | 0.012762 | 0.023822 | -0.008245 | 0.015263 | 0.048023 | 0.030194 | -0.046611 | 0.027806 | 34.609 | Yes |
| rs72755233 | 15 | 100692953 | A/G | -0.067792 | 0.012990 | 0.013854 | 0.025788 | -0.057035 | 0.024164 | -0.017989 | 0.015223 | 0.006542 | 0.030318 | 0.035339 | 0.028365 | 27.236 | No |
| rs78008686 | 16 | 71455088 | T/C | 0.096667 | 0.019265 | -0.143425 | 0.037455 | -0.004307 | 0.035298 | -0.012763 | 0.022620 | -0.043157 | 0.044369 | 0.044649 | 0.041240 | 25.178 | No |
| rs542939 | 17 | 27889986 | C/T | 0.046985 | 0.008690 | -0.024395 | 0.017121 | -0.006971 | 0.015956 | 0.015553 | 0.010257 | -0.015503 | 0.020335 | -0.016775 | 0.018798 | 29.233 | No |
| rs7405472 | 17 | 43222942 | C/G | -0.044347 | 0.009106 | 0.002892 | 0.018116 | 0.025140 | 0.016732 | -0.006528 | 0.010871 | -0.015185 | 0.021443 | 0.023395 | 0.019638 | 23.718 | No |
| rs9905385 | 17 | 59498250 | G/A | -0.063253 | 0.009021 | 0.017280 | 0.017817 | 0.008655 | 0.016324 | 0.015383 | 0.010815 | -0.008385 | 0.021197 | -0.013835 | 0.019196 | 49.165 | Yes |
| rs2854201 | 17 | 61947754 | A/G | 0.053546 | 0.009413 | -0.002523 | 0.018641 | -0.004038 | 0.017185 | -0.007278 | 0.011235 | 0.007707 | 0.022152 | 0.020619 | 0.020180 | 32.359 | Yes |
| rs35699973 | 18 | 20726731 | A/G | 0.059643 | 0.010361 | -0.014914 | 0.020965 | 0.038472 | 0.019123 | -0.021426 | 0.012330 | -0.007456 | 0.024797 | 0.040491 | 0.022459 | 33.137 | Yes |
| rs6054427 | 20 | 6635266 | A/G | -0.047730 | 0.008766 | 0.028634 | 0.017591 | -0.028130 | 0.016171 | -0.008732 | 0.010529 | 0.024417 | 0.021011 | -0.010065 | 0.019101 | 29.647 | No |
| rs143384 | 20 | 34025756 | G/A | 0.068549 | 0.008393 | 0.024968 | 0.016895 | 0.015584 | 0.015716 | 0.012066 | 0.009910 | -0.003305 | 0.020009 | -0.002626 | 0.018505 | 66.706 | Yes |
| rs3827339 | 22 | 33113688 | C/A | -0.052710 | 0.011359 | 0.030721 | 0.022258 | 0.022464 | 0.020529 | -0.020929 | 0.013580 | 0.016684 | 0.026515 | 0.024340 | 0.024270 | 21.533 | No |
| rs112004665 | 22 | 43637078 | T/C | -0.068016 | 0.013478 | 0.052076 | 0.026973 | 0.074933 | 0.024873 | -0.004219 | 0.016108 | 0.073970 | 0.032061 | -0.063976 | 0.029568 | 25.467 | No |

**Table S451:** Height $\rightarrow$ Migraine (74 SNPs, 30 at the stricter selection threshold)

| | | | | Exposure | | | | | | Outcome | | | | | | | |
|---|---|---|---|---|---|---|---|---|---|---|---|---|---|---|---|---|---|
| SNP | Chr | Position (bp) | EA/OA | $\hat{\gamma}_o$ | SE | $\hat{\gamma}_f$ | SE | $\hat{\gamma}_m$ | SE | $\hat{\beta}_o$ | SE | $\hat{\beta}_f$ | SE | $\hat{\beta}_m$ | SE | $F$ | Strict |
| rs721651 | 1 | 41563329 | C/A | -0.060690 | 0.010260 | 0.021075 | 0.020269 | 0.009006 | 0.018653 | 0.004772 | 0.003996 | -0.011558 | 0.008000 | 0.003904 | 0.007331 | 34.990 | Yes |
| rs945748 | 1 | 103483514 | T/C | -0.043491 | 0.008968 | 0.032649 | 0.017922 | 0.007728 | 0.016822 | -0.000541 | 0.003462 | -0.006325 | 0.007006 | 0.008420 | 0.006548 | 23.518 | No |
| rs61806196 | 1 | 119439951 | T/C | -0.108824 | 0.023418 | 0.122363 | 0.044189 | 0.012165 | 0.042512 | -0.009764 | 0.009037 | 0.034187 | 0.017339 | -0.012896 | 0.016522 | 21.595 | No |
| rs60077625 | 1 | 172098794 | A/G | 0.042251 | 0.009131 | 0.001804 | 0.017959 | -0.006785 | 0.016514 | 0.002439 | 0.003586 | 0.003824 | 0.007099 | -0.011887 | 0.006447 | 21.411 | No |
| rs12048049 | 1 | 218597297 | G/C | 0.048280 | 0.009447 | 0.001287 | 0.018748 | -0.017350 | 0.017264 | 0.003926 | 0.003699 | 0.004867 | 0.007403 | -0.008375 | 0.006781 | 26.118 | No |
| rs6720580 | 2 | 25270433 | C/T | 0.048594 | 0.008610 | -0.012745 | 0.017340 | -0.013117 | 0.015801 | -0.001001 | 0.003400 | 0.006754 | 0.006808 | -0.005036 | 0.006164 | 31.854 | Yes |
| rs3791679 | 2 | 56096892 | G/A | -0.072348 | 0.009832 | 0.016294 | 0.019742 | -0.021444 | 0.018310 | -0.002445 | 0.003783 | 0.000661 | 0.007720 | 0.001964 | 0.007118 | 54.146 | Yes |
| rs114707893 | 2 | 97566051 | T/C | -0.136710 | 0.026858 | 0.077278 | 0.052821 | 0.043739 | 0.049385 | 0.022203 | 0.010258 | -0.006367 | 0.020643 | -0.036134 | 0.019126 | 25.909 | No |
| rs921968 | 2 | 219272294 | T/G | 0.041795 | 0.008377 | -0.035530 | 0.016719 | 0.006683 | 0.015546 | -0.000275 | 0.003220 | 0.012688 | 0.006540 | -0.010453 | 0.006048 | 24.893 | No |
| rs55733211 | 2 | 220177603 | A/G | -0.156139 | 0.029340 | 0.085349 | 0.058089 | 0.045943 | 0.054644 | 0.022239 | 0.011363 | -0.049778 | 0.022876 | 0.009496 | 0.021283 | 28.321 | No |
| rs34855814 | 2 | 239795107 | T/C | -0.039908 | 0.008320 | 0.040431 | 0.016253 | 0.024668 | 0.015312 | 0.001798 | 0.003207 | 0.000721 | 0.006372 | -0.003356 | 0.005974 | 23.008 | No |
| rs2012641 | 3 | 37945154 | T/C | 0.054520 | 0.011421 | -0.023254 | 0.022455 | -0.060421 | 0.020938 | 0.000274 | 0.004433 | -0.002806 | 0.008812 | 0.002603 | 0.008136 | 22.788 | No |
| rs2564923 | 3 | 53103262 | G/A | -0.042782 | 0.008706 | 0.009493 | 0.017220 | 0.007710 | 0.015770 | -0.008944 | 0.003410 | 0.013587 | 0.006798 | 0.000031 | 0.006175 | 24.148 | No |
| rs6764764 | 3 | 134331167 | T/C | -0.041979 | 0.008785 | 0.006804 | 0.017523 | 0.036372 | 0.016148 | -0.006533 | 0.003454 | -0.008870 | 0.006900 | 0.019024 | 0.006296 | 22.834 | No |
| rs1344672 | 3 | 141125705 | G/C | 0.059563 | 0.008262 | 0.014313 | 0.016500 | 0.033567 | 0.015636 | -0.002499 | 0.003174 | 0.000504 | 0.006444 | 0.004103 | 0.006075 | 51.974 | Yes |
| rs764129 | 3 | 185547917 | T/C | 0.045099 | 0.008705 | -0.031237 | 0.017467 | -0.001044 | 0.015884 | 0.003712 | 0.003438 | -0.001460 | 0.006871 | -0.005870 | 0.006199 | 26.841 | No |
| rs13103931 | 4 | 17892400 | G/T | -0.073771 | 0.012267 | -0.018240 | 0.024278 | -0.002452 | 0.022291 | 0.000237 | 0.004774 | -0.000097 | 0.009508 | -0.002088 | 0.008716 | 36.166 | Yes |
| rs17720753 | 4 | 145578667 | C/T | 0.053938 | 0.008346 | -0.001731 | 0.016435 | 0.000215 | 0.015435 | -0.008143 | 0.003200 | 0.008124 | 0.006423 | 0.007480 | 0.006005 | 41.767 | Yes |
| rs35568075 | 4 | 172998242 | G/A | -0.040303 | 0.008647 | 0.017321 | 0.017268 | 0.055976 | 0.015902 | -0.000311 | 0.003406 | -0.005081 | 0.006832 | 0.006182 | 0.006241 | 21.724 | No |
| rs3846512 | 5 | 55022038 | C/T | -0.045433 | 0.008757 | 0.016547 | 0.017284 | 0.009777 | 0.015852 | -0.002002 | 0.003447 | 0.005811 | 0.006829 | -0.003163 | 0.006212 | 26.917 | No |
| rs4916664 | 5 | 88306561 | T/C | -0.043319 | 0.008566 | 0.013542 | 0.016923 | 0.014648 | 0.015502 | -0.002980 | 0.003368 | 0.003531 | 0.006694 | 0.003447 | 0.006064 | 25.574 | No |
| rs74528835 | 5 | 122028219 | G/A | -0.097937 | 0.021368 | 0.043307 | 0.042596 | 0.118188 | 0.041032 | -0.003211 | 0.008190 | 0.000756 | 0.016733 | 0.014601 | 0.015911 | 21.007 | No |
| rs56083751 | 5 | 131664638 | A/T | 0.039877 | 0.008583 | -0.001561 | 0.016903 | -0.003583 | 0.015535 | 0.000348 | 0.003378 | 0.007474 | 0.006669 | -0.009259 | 0.006053 | 21.586 | No |
| rs888678 | 5 | 134409321 | A/G | -0.039791 | 0.008438 | 0.025467 | 0.016690 | 0.008320 | 0.015667 | -0.002789 | 0.003237 | 0.009874 | 0.006533 | -0.004002 | 0.006105 | 22.238 | No |
| rs12198986 | 6 | 7720059 | A/G | 0.050642 | 0.008236 | -0.015788 | 0.016384 | 0.010015 | 0.015301 | 0.003199 | 0.003165 | 0.011130 | 0.006393 | -0.016083 | 0.005952 | 37.808 | Yes |

**Table S451:** Height → Migraine (74 SNPs, 30 at the stricter selection threshold) (continued)

| | | | | Exposure | | | | | | Outcome | | | | | | | |
|---|---|---|---|---|---|---|---|---|---|---|---|---|---|---|---|---|---|
| SNP | Chr | Position (bp) | EA/OA | $\hat{\gamma}_o$ | SE | $\hat{\gamma}_f$ | SE | $\hat{\gamma}_m$ | SE | $\hat{\beta}_o$ | SE | $\hat{\beta}_f$ | SE | $\hat{\beta}_m$ | SE | $F$ | Strict |
| rs41271299 | 6 | 19839415 | T/C | 0.118654 | 0.018661 | 0.001657 | 0.036630 | 0.023292 | 0.034846 | -0.002201 | 0.007159 | -0.015532 | 0.014322 | 0.022607 | 0.013557 | 40.429 | Yes |
| rs7766641 | 6 | 26184102 | A/G | -0.060900 | 0.009435 | -0.030328 | 0.018715 | 0.025731 | 0.017390 | 0.000153 | 0.003624 | -0.004504 | 0.007282 | 0.002500 | 0.006758 | 41.663 | Yes |
| rs2736171 | 6 | 31595487 | G/A | -0.044327 | 0.008623 | 0.034145 | 0.017312 | -0.026108 | 0.016122 | 0.002716 | 0.003332 | -0.003394 | 0.006795 | -0.002818 | 0.006295 | 26.425 | No |
| rs34942621 | 6 | 33646861 | T/C | -0.064512 | 0.012255 | 0.038371 | 0.024579 | 0.055010 | 0.022921 | 0.006249 | 0.004701 | -0.003029 | 0.009627 | -0.008388 | 0.008933 | 27.711 | No |
| rs2797964 | 6 | 34185755 | T/C | -0.092294 | 0.014724 | 0.031515 | 0.029688 | -0.030223 | 0.027123 | -0.003215 | 0.005682 | 0.011494 | 0.011564 | -0.005946 | 0.010545 | 39.291 | Yes |
| rs9401883 | 6 | 126797111 | G/A | 0.040676 | 0.008526 | -0.012483 | 0.017064 | 0.030332 | 0.015634 | 0.002732 | 0.003362 | -0.000815 | 0.006753 | -0.005905 | 0.006148 | 22.761 | No |
| rs6570507 | 6 | 142679572 | A/G | -0.051327 | 0.009060 | -0.051904 | 0.017839 | 0.035117 | 0.016768 | 0.000948 | 0.003480 | -0.005567 | 0.006970 | 0.003495 | 0.006516 | 32.095 | Yes |
| rs798497 | 7 | 2795957 | G/A | -0.050050 | 0.008864 | -0.022422 | 0.017634 | -0.003661 | 0.016585 | 0.001212 | 0.003418 | 0.004014 | 0.006884 | -0.005911 | 0.006444 | 31.882 | Yes |
| rs520161 | 7 | 28210660 | C/T | -0.051040 | 0.009084 | 0.008804 | 0.018014 | -0.009387 | 0.016961 | -0.000943 | 0.003482 | 0.008410 | 0.007034 | -0.005347 | 0.006593 | 31.569 | Yes |
| rs42041 | 7 | 92246744 | G/C | 0.068559 | 0.009616 | -0.010878 | 0.018930 | 0.004470 | 0.017741 | -0.007147 | 0.003686 | 0.022487 | 0.007397 | -0.005343 | 0.006900 | 50.832 | Yes |
| rs12056672 | 8 | 57177012 | A/G | 0.055769 | 0.010036 | -0.027666 | 0.019981 | 0.011443 | 0.018384 | 0.001110 | 0.003927 | -0.001819 | 0.007880 | -0.003949 | 0.007206 | 30.879 | Yes |
| rs17212354 | 8 | 74097990 | C/T | -0.056936 | 0.012416 | 0.048250 | 0.024248 | 0.056857 | 0.022805 | 0.004151 | 0.004807 | -0.011300 | 0.009501 | 0.002422 | 0.008884 | 21.029 | No |
| rs6470764 | 8 | 130725665 | T/C | -0.053513 | 0.010193 | 0.007093 | 0.020210 | 0.000017 | 0.018917 | -0.001040 | 0.003916 | 0.001274 | 0.007896 | -0.000040 | 0.007379 | 27.562 | No |
| rs733254 | 8 | 135638632 | A/C | -0.046067 | 0.009118 | 0.014804 | 0.018248 | 0.024046 | 0.017110 | -0.001414 | 0.003503 | 0.009595 | 0.007112 | -0.007052 | 0.006653 | 25.526 | No |
| rs11144688 | 9 | 78542286 | A/G | -0.064769 | 0.012761 | 0.015153 | 0.024969 | 0.008357 | 0.023520 | -0.008441 | 0.004881 | 0.015289 | 0.009708 | 0.002469 | 0.009102 | 25.761 | No |
| rs2274692 | 9 | 98224360 | G/C | 0.050500 | 0.008903 | 0.012802 | 0.017848 | -0.029045 | 0.016300 | 0.002187 | 0.003499 | -0.008084 | 0.007036 | 0.004106 | 0.006384 | 32.174 | Yes |
| rs7856267 | 9 | 99131139 | C/T | 0.059198 | 0.010707 | -0.025504 | 0.020968 | 0.000653 | 0.019514 | 0.002479 | 0.004154 | -0.008316 | 0.008258 | 0.005570 | 0.007616 | 30.569 | Yes |
| rs12156470 | 9 | 119150166 | G/T | 0.048958 | 0.010494 | -0.072819 | 0.020528 | -0.007287 | 0.019177 | -0.001429 | 0.004114 | 0.004679 | 0.008106 | -0.001781 | 0.007482 | 21.765 | No |
| rs7466269 | 9 | 133464084 | G/A | -0.043940 | 0.008575 | -0.008515 | 0.017133 | 0.030863 | 0.016120 | 0.002723 | 0.003303 | 0.003251 | 0.006710 | -0.011283 | 0.006270 | 26.257 | No |
| rs7092536 | 10 | 81131332 | C/A | -0.043210 | 0.008685 | 0.026210 | 0.017191 | -0.004988 | 0.015697 | 0.000739 | 0.003400 | -0.003942 | 0.006772 | 0.006482 | 0.006143 | 24.753 | No |
| rs10883103 | 10 | 100220280 | G/A | -0.043356 | 0.008957 | 0.053694 | 0.017822 | 0.017831 | 0.016555 | 0.004742 | 0.003509 | -0.011329 | 0.007042 | 0.001090 | 0.006477 | 23.430 | No |
| rs7952436 | 11 | 67024534 | T/C | -0.136669 | 0.014889 | 0.015404 | 0.029136 | 0.036298 | 0.027368 | -0.005142 | 0.005715 | -0.004336 | 0.011402 | 0.020284 | 0.010690 | 84.258 | Yes |
| rs11049681 | 12 | 28661655 | G/A | -0.054792 | 0.008822 | 0.050591 | 0.017538 | -0.024439 | 0.016504 | -0.002144 | 0.003384 | 0.005121 | 0.006852 | 0.003351 | 0.006409 | 38.574 | Yes |
| rs7959830 | 12 | 66347368 | T/G | -0.065009 | 0.008671 | 0.012622 | 0.017417 | -0.001016 | 0.016030 | 0.004023 | 0.003413 | 0.000064 | 0.006880 | -0.005322 | 0.006270 | 56.209 | Yes |
| rs10748128 | 12 | 69827658 | T/G | 0.040045 | 0.008696 | 0.004144 | 0.017185 | -0.010979 | 0.016188 | 0.001800 | 0.003339 | 0.001580 | 0.006731 | -0.005149 | 0.006306 | 21.206 | No |

**Table S451:** Height $\rightarrow$ Migraine (74 SNPs, 30 at the stricter selection threshold) (continued)

| | | | | Exposure | | | | | | Outcome | | | | | | | |
|---|---|---|---|---|---|---|---|---|---|---|---|---|---|---|---|---|---|
| SNP | Chr | Position (bp) | EA/OA | $\hat{\gamma}_o$ | SE | $\hat{\gamma}_f$ | SE | $\hat{\gamma}_m$ | SE | $\hat{\beta}_o$ | SE | $\hat{\beta}_f$ | SE | $\hat{\beta}_m$ | SE | $F$ | Strict |
| rs2072593 | 12 | 93970026 | C/T | 0.056006 | 0.010114 | 0.004051 | 0.020202 | -0.018777 | 0.018881 | -0.001641 | 0.003886 | 0.004933 | 0.007918 | -0.002530 | 0.007398 | 30.664 | Yes |
| rs12829636 | 12 | 94639322 | G/A | 0.085904 | 0.018137 | -0.078389 | 0.035423 | -0.083420 | 0.033679 | 0.002385 | 0.007006 | 0.012164 | 0.013791 | -0.015214 | 0.013004 | 22.433 | No |
| rs10778161 | 12 | 102367384 | G/A | 0.045063 | 0.009394 | -0.016912 | 0.018761 | -0.019555 | 0.017279 | -0.003468 | 0.003697 | 0.019872 | 0.007429 | -0.012683 | 0.006761 | 23.011 | No |
| rs4942901 | 13 | 50548415 | T/C | 0.055032 | 0.009617 | -0.027043 | 0.019577 | 0.003686 | 0.017854 | 0.006301 | 0.003769 | -0.014484 | 0.007722 | 0.008015 | 0.007007 | 32.745 | Yes |
| rs2295164 | 14 | 92450384 | T/C | -0.047776 | 0.008496 | 0.041482 | 0.016798 | -0.001718 | 0.015497 | -0.005660 | 0.003364 | 0.012978 | 0.006638 | -0.002667 | 0.006049 | 31.622 | Yes |
| rs12592845 | 15 | 48684958 | T/C | -0.067784 | 0.014536 | 0.022943 | 0.028821 | 0.039249 | 0.026937 | -0.003765 | 0.005591 | 0.002104 | 0.011253 | 0.004482 | 0.010498 | 21.745 | No |
| rs35874463 | 15 | 67457698 | G/A | 0.080600 | 0.017213 | 0.001369 | 0.035040 | 0.012272 | 0.033075 | 0.010803 | 0.006619 | -0.009962 | 0.013653 | -0.006401 | 0.012787 | 21.926 | No |
| rs5742915 | 15 | 74336633 | C/T | 0.039501 | 0.008262 | -0.007920 | 0.016312 | -0.002092 | 0.015112 | 0.006268 | 0.003190 | -0.009846 | 0.006377 | -0.000052 | 0.005882 | 22.858 | No |
| rs4842838 | 15 | 84582124 | T/G | 0.056720 | 0.008263 | 0.015479 | 0.016357 | -0.026576 | 0.015346 | 0.003012 | 0.003176 | -0.005270 | 0.006384 | -0.001701 | 0.005965 | 47.119 | Yes |
| rs1516796 | 15 | 89353798 | A/C | 0.039288 | 0.008578 | -0.001272 | 0.016858 | -0.009328 | 0.015517 | -0.000008 | 0.003370 | -0.001689 | 0.006673 | 0.000421 | 0.006081 | 20.977 | No |
| rs28407189 | 15 | 89400680 | G/A | -0.138346 | 0.023735 | 0.047370 | 0.048157 | -0.080222 | 0.045666 | 0.002564 | 0.009140 | -0.013082 | 0.018820 | 0.009634 | 0.017738 | 33.975 | Yes |
| rs12148547 | 15 | 89446301 | A/G | -0.047538 | 0.009420 | 0.054422 | 0.018609 | -0.003463 | 0.017088 | -0.002137 | 0.003683 | 0.010789 | 0.007340 | -0.007819 | 0.006703 | 25.467 | No |
| rs2871865 | 15 | 99194896 | G/C | -0.075896 | 0.012901 | 0.012448 | 0.025747 | 0.012762 | 0.023822 | -0.006029 | 0.004955 | 0.010886 | 0.010013 | 0.000842 | 0.009238 | 34.609 | Yes |
| rs72755233 | 15 | 100692953 | A/G | -0.067792 | 0.012990 | 0.013854 | 0.025788 | -0.057035 | 0.024164 | 0.001229 | 0.004992 | 0.001294 | 0.010085 | -0.001689 | 0.009447 | 27.236 | No |
| rs78008686 | 16 | 71455088 | T/C | 0.096667 | 0.019265 | -0.143425 | 0.037455 | -0.004307 | 0.035298 | 0.002616 | 0.007430 | 0.002328 | 0.014665 | -0.011144 | 0.013755 | 25.178 | No |
| rs542939 | 17 | 27889986 | C/T | 0.046985 | 0.008690 | -0.024395 | 0.017121 | -0.006971 | 0.015956 | 0.000141 | 0.003344 | -0.013329 | 0.006724 | 0.011704 | 0.006215 | 29.233 | No |
| rs7405472 | 17 | 43222942 | C/G | -0.044347 | 0.009106 | 0.002892 | 0.018116 | 0.025140 | 0.016732 | -0.002562 | 0.003582 | 0.010074 | 0.007142 | -0.003718 | 0.006527 | 23.718 | No |
| rs9905385 | 17 | 59498250 | G/A | -0.063253 | 0.009021 | 0.017280 | 0.017817 | 0.008655 | 0.016324 | 0.003837 | 0.003545 | -0.010464 | 0.007003 | 0.005641 | 0.006351 | 49.165 | Yes |
| rs2854201 | 17 | 61947754 | A/G | 0.053546 | 0.009413 | -0.002523 | 0.018641 | -0.004038 | 0.017185 | 0.001407 | 0.003684 | 0.008785 | 0.007316 | -0.014749 | 0.006676 | 32.359 | Yes |
| rs35699973 | 18 | 20726731 | A/G | 0.059643 | 0.010361 | -0.014914 | 0.020965 | 0.038472 | 0.019123 | -0.001124 | 0.004028 | 0.005089 | 0.008200 | -0.002013 | 0.007450 | 33.137 | Yes |
| rs6054427 | 20 | 6635266 | A/G | -0.047730 | 0.008766 | 0.028634 | 0.017591 | -0.028130 | 0.016171 | 0.005291 | 0.003454 | -0.002428 | 0.006947 | -0.006632 | 0.006322 | 29.647 | No |
| rs143384 | 20 | 34025756 | G/A | 0.068549 | 0.008393 | 0.024968 | 0.016895 | 0.015584 | 0.015716 | -0.001237 | 0.003224 | 0.001351 | 0.006590 | -0.001412 | 0.006126 | 66.706 | Yes |
| rs3827339 | 22 | 33113688 | C/A | -0.052710 | 0.011359 | 0.030721 | 0.022258 | 0.022464 | 0.020529 | 0.001779 | 0.004428 | 0.001761 | 0.008787 | -0.005749 | 0.008049 | 21.533 | No |
| rs112004665 | 22 | 43637078 | T/C | -0.068016 | 0.013478 | 0.052076 | 0.026973 | 0.074933 | 0.024873 | -0.007134 | 0.005243 | 0.002556 | 0.010607 | 0.008216 | 0.009754 | 25.467 | No |

**Table S452:** Height $\rightarrow$ Morningness (74 SNPs, 30 at the stricter selection threshold)

| | | | | Exposure | | | | | | Outcome | | | | | | | |
|---|---|---|---|---|---|---|---|---|---|---|---|---|---|---|---|---|---|
| SNP | Chr | Position (bp) | EA/OA | $\hat{\gamma}_o$ | SE | $\hat{\gamma}_f$ | SE | $\hat{\gamma}_m$ | SE | $\hat{\beta}_o$ | SE | $\hat{\beta}_f$ | SE | $\hat{\beta}_m$ | SE | $F$ | Strict |
| rs721651 | 1 | 41563329 | C/A | -0.060690 | 0.010260 | 0.021075 | 0.020269 | 0.009006 | 0.018653 | 0.022268 | 0.012539 | 0.011552 | 0.025135 | -0.042575 | 0.022979 | 34.990 | Yes |
| rs945748 | 1 | 103483514 | T/C | -0.043491 | 0.008968 | 0.032649 | 0.017922 | 0.007728 | 0.016822 | 0.003640 | 0.010891 | -0.006232 | 0.022089 | 0.003478 | 0.020620 | 23.518 | No |
| rs61806196 | 1 | 119439951 | T/C | -0.108824 | 0.023418 | 0.122363 | 0.044189 | 0.012165 | 0.042512 | 0.029153 | 0.028372 | -0.079797 | 0.054383 | 0.028346 | 0.052101 | 21.595 | No |
| rs60077625 | 1 | 172098794 | A/G | 0.042251 | 0.009131 | 0.001804 | 0.017959 | -0.006785 | 0.016514 | 0.002040 | 0.011277 | 0.013314 | 0.022362 | -0.014771 | 0.020328 | 21.411 | No |
| rs12048049 | 1 | 218597297 | G/C | 0.048280 | 0.009447 | 0.001287 | 0.018748 | -0.017350 | 0.017264 | 0.005144 | 0.011615 | -0.039732 | 0.023266 | 0.038076 | 0.021278 | 26.118 | No |
| rs6720580 | 2 | 25270433 | C/T | 0.048594 | 0.008610 | -0.012745 | 0.017340 | -0.013117 | 0.015801 | 0.027477 | 0.010661 | -0.022850 | 0.021462 | -0.017090 | 0.019411 | 31.854 | Yes |
| rs3791679 | 2 | 56096892 | G/A | -0.072348 | 0.009832 | 0.016294 | 0.019742 | -0.021444 | 0.018310 | 0.005853 | 0.011894 | -0.035354 | 0.024302 | 0.022515 | 0.022446 | 54.146 | Yes |
| rs114707893 | 2 | 97566051 | T/C | -0.136710 | 0.026858 | 0.077278 | 0.052821 | 0.043739 | 0.049385 | -0.027626 | 0.032319 | 0.026439 | 0.064628 | 0.074188 | 0.060007 | 25.909 | No |
| rs921968 | 2 | 219272294 | T/G | 0.041795 | 0.008377 | -0.035530 | 0.016719 | 0.006683 | 0.015546 | -0.005272 | 0.010133 | -0.003689 | 0.020561 | 0.022871 | 0.019034 | 24.893 | No |
| rs55733211 | 2 | 220177603 | A/G | -0.156139 | 0.029340 | 0.085349 | 0.058089 | 0.045943 | 0.054644 | -0.058949 | 0.035602 | 0.155260 | 0.071974 | -0.041795 | 0.067201 | 28.321 | No |
| rs34855814 | 2 | 239795107 | T/C | -0.039908 | 0.008320 | 0.040431 | 0.016253 | 0.024668 | 0.015312 | -0.018021 | 0.010091 | 0.017765 | 0.020058 | 0.014724 | 0.018788 | 23.008 | No |
| rs2012641 | 3 | 37945154 | T/C | 0.054520 | 0.011421 | -0.023254 | 0.022455 | -0.060421 | 0.020938 | -0.002039 | 0.013948 | -0.021069 | 0.027830 | 0.036242 | 0.025710 | 22.788 | No |
| rs2564923 | 3 | 53103262 | G/A | -0.042782 | 0.008706 | 0.009493 | 0.017220 | 0.007710 | 0.015770 | -0.004568 | 0.010719 | 0.015098 | 0.021412 | -0.002136 | 0.019446 | 24.148 | No |
| rs6764764 | 3 | 134331167 | T/C | -0.041979 | 0.008785 | 0.006804 | 0.017523 | 0.036372 | 0.016148 | 0.002529 | 0.010832 | 0.009743 | 0.021795 | 0.000815 | 0.019889 | 22.834 | No |
| rs1344672 | 3 | 141125705 | G/C | 0.059563 | 0.008262 | 0.014313 | 0.016500 | 0.033567 | 0.015636 | -0.016677 | 0.009987 | 0.024549 | 0.020323 | 0.010419 | 0.019126 | 51.974 | Yes |
| rs764129 | 3 | 185547917 | T/C | 0.045099 | 0.008705 | -0.031237 | 0.017467 | -0.001044 | 0.015884 | -0.000527 | 0.010790 | -0.010439 | 0.021698 | 0.026491 | 0.019578 | 26.841 | No |
| rs13103931 | 4 | 17892400 | G/T | -0.073771 | 0.012267 | -0.018240 | 0.024278 | -0.002452 | 0.022291 | 0.012067 | 0.014986 | 0.018678 | 0.029893 | -0.047543 | 0.027376 | 36.166 | Yes |
| rs17720753 | 4 | 145578667 | C/T | 0.053938 | 0.008346 | -0.001731 | 0.016435 | 0.000215 | 0.015435 | -0.006688 | 0.010074 | -0.010095 | 0.020298 | 0.021649 | 0.018955 | 41.767 | Yes |
| rs35568075 | 4 | 172998242 | G/A | -0.040303 | 0.008647 | 0.017321 | 0.017268 | 0.055976 | 0.015902 | -0.015181 | 0.010686 | 0.033581 | 0.021473 | -0.003111 | 0.019609 | 21.724 | No |
| rs3846512 | 5 | 55022038 | C/T | -0.045433 | 0.008757 | 0.016547 | 0.017284 | 0.009777 | 0.015852 | -0.008721 | 0.010811 | -0.010931 | 0.021490 | 0.031052 | 0.019546 | 26.917 | No |
| rs4916664 | 5 | 88306561 | T/C | -0.043319 | 0.008566 | 0.013542 | 0.016923 | 0.014648 | 0.015502 | -0.007196 | 0.010568 | 0.001684 | 0.021050 | 0.014773 | 0.019104 | 25.574 | No |
| rs74528835 | 5 | 122028219 | G/A | -0.097937 | 0.021368 | 0.043307 | 0.042596 | 0.118188 | 0.041032 | -0.001766 | 0.025869 | 0.041097 | 0.052906 | -0.036537 | 0.050414 | 21.007 | No |
| rs56083751 | 5 | 131664638 | A/T | 0.039877 | 0.008583 | -0.001561 | 0.016903 | -0.003583 | 0.015535 | 0.015478 | 0.010592 | -0.006672 | 0.021025 | -0.030973 | 0.019099 | 21.586 | No |
| rs888678 | 5 | 134409321 | A/G | -0.039791 | 0.008438 | 0.025467 | 0.016690 | 0.008320 | 0.015667 | 0.007162 | 0.010181 | -0.035215 | 0.020575 | 0.009887 | 0.019214 | 22.238 | No |
| rs12198986 | 6 | 7720059 | A/G | 0.050642 | 0.008236 | -0.015788 | 0.016384 | 0.010015 | 0.015301 | -0.001757 | 0.009954 | 0.008247 | 0.020157 | -0.005173 | 0.018747 | 37.808 | Yes |

**Table S452:** Height $\rightarrow$ Morningness (74 SNPs, 30 at the stricter selection threshold) (continued)

| | | | | Exposure | | | | | | Outcome | | | | | | | |
|---|---|---|---|---|---|---|---|---|---|---|---|---|---|---|---|---|---|
| SNP | Chr | Position (bp) | EA/OA | $\hat{\gamma}_o$ | SE | $\hat{\gamma}_f$ | SE | $\hat{\gamma}_m$ | SE | $\hat{\beta}_o$ | SE | $\hat{\beta}_f$ | SE | $\hat{\beta}_m$ | SE | $F$ | Strict |
| rs41271299 | 6 | 19839415 | T/C | 0.118654 | 0.018661 | 0.001657 | 0.036630 | 0.023292 | 0.034846 | -0.026260 | 0.022557 | 0.057166 | 0.045191 | -0.026375 | 0.042641 | 40.429 | Yes |
| rs7766641 | 6 | 26184102 | A/G | -0.060900 | 0.009435 | -0.030328 | 0.018715 | 0.025731 | 0.017390 | -0.017079 | 0.011410 | 0.054176 | 0.023022 | -0.027622 | 0.021363 | 41.663 | Yes |
| rs2736171 | 6 | 31595487 | G/A | -0.044327 | 0.008623 | 0.034145 | 0.017312 | -0.026108 | 0.016122 | 0.004183 | 0.010492 | 0.011447 | 0.021428 | -0.024549 | 0.019842 | 26.425 | No |
| rs34942621 | 6 | 33646861 | T/C | -0.064512 | 0.012255 | 0.038371 | 0.024579 | 0.055010 | 0.022921 | -0.028445 | 0.014791 | 0.020559 | 0.030331 | 0.037025 | 0.028135 | 27.711 | No |
| rs2797964 | 6 | 34185755 | T/C | -0.092294 | 0.014724 | 0.031515 | 0.029688 | -0.030223 | 0.027123 | 0.006797 | 0.017880 | 0.044213 | 0.036428 | -0.031050 | 0.033141 | 39.291 | Yes |
| rs9401883 | 6 | 126797111 | G/A | 0.040676 | 0.008526 | -0.012483 | 0.017064 | 0.030332 | 0.015634 | 0.007725 | 0.010542 | 0.008892 | 0.021287 | -0.021288 | 0.019359 | 22.761 | No |
| rs6570507 | 6 | 142679572 | A/G | -0.051327 | 0.009060 | -0.051904 | 0.017839 | 0.035117 | 0.016768 | 0.007474 | 0.010957 | 0.013213 | 0.022037 | -0.022288 | 0.020595 | 32.095 | Yes |
| rs798497 | 7 | 2795957 | G/A | -0.050050 | 0.008864 | -0.022422 | 0.017634 | -0.003661 | 0.016585 | -0.000727 | 0.010760 | -0.013371 | 0.021731 | 0.009708 | 0.020334 | 31.882 | Yes |
| rs520161 | 7 | 28210660 | C/T | -0.051040 | 0.009084 | 0.008804 | 0.018014 | -0.009387 | 0.016961 | 0.000201 | 0.010962 | 0.014955 | 0.022217 | -0.008888 | 0.020761 | 31.569 | Yes |
| rs42041 | 7 | 92246744 | G/C | 0.068559 | 0.009616 | -0.010878 | 0.018930 | 0.004470 | 0.017741 | -0.011028 | 0.011611 | 0.002307 | 0.023271 | 0.014613 | 0.021693 | 50.832 | Yes |
| rs12056672 | 8 | 57177012 | A/G | 0.055769 | 0.010036 | -0.027666 | 0.019981 | 0.011443 | 0.018384 | 0.013383 | 0.012315 | -0.012577 | 0.024772 | -0.008385 | 0.022649 | 30.879 | Yes |
| rs17212354 | 8 | 74097990 | C/T | -0.056936 | 0.012416 | 0.048250 | 0.024248 | 0.056857 | 0.022805 | 0.008818 | 0.015122 | 0.014754 | 0.029997 | -0.032275 | 0.028052 | 21.029 | No |
| rs6470764 | 8 | 130725665 | T/C | -0.053513 | 0.010193 | 0.007093 | 0.020210 | 0.000017 | 0.018917 | 0.035272 | 0.012332 | -0.032711 | 0.024880 | -0.035775 | 0.023203 | 27.562 | No |
| rs733254 | 8 | 135638632 | A/C | -0.046067 | 0.009118 | 0.014804 | 0.018248 | 0.024046 | 0.017110 | 0.016129 | 0.011026 | -0.057603 | 0.022421 | 0.041715 | 0.020953 | 25.526 | No |
| rs11144688 | 9 | 78542286 | A/G | -0.064769 | 0.012761 | 0.015153 | 0.024969 | 0.008357 | 0.023520 | 0.029259 | 0.015366 | -0.039067 | 0.030700 | -0.008764 | 0.028772 | 25.761 | No |
| rs2274692 | 9 | 98224360 | G/C | 0.050500 | 0.008903 | 0.012802 | 0.017848 | -0.029045 | 0.016300 | -0.002477 | 0.010980 | -0.000228 | 0.022148 | 0.008758 | 0.020085 | 32.174 | Yes |
| rs7856267 | 9 | 99131139 | C/T | 0.059198 | 0.010707 | -0.025504 | 0.020968 | 0.000653 | 0.019514 | -0.001516 | 0.013100 | 0.003946 | 0.026010 | -0.010388 | 0.023974 | 30.569 | Yes |
| rs12156470 | 9 | 119150166 | G/T | 0.048958 | 0.010494 | -0.072819 | 0.020528 | -0.007287 | 0.019177 | -0.003288 | 0.012910 | 0.035759 | 0.025544 | -0.021325 | 0.023611 | 21.765 | No |
| rs7466269 | 9 | 133464084 | G/A | -0.043940 | 0.008575 | -0.008515 | 0.017133 | 0.030863 | 0.016120 | 0.003651 | 0.010376 | 0.005282 | 0.021100 | -0.005060 | 0.019726 | 26.257 | No |
| rs7092536 | 10 | 81131332 | C/A | -0.043210 | 0.008685 | 0.026210 | 0.017191 | -0.004988 | 0.015697 | -0.009960 | 0.010676 | 0.013181 | 0.021281 | 0.007056 | 0.019285 | 24.753 | No |
| rs10883103 | 10 | 100220280 | G/A | -0.043356 | 0.008957 | 0.053694 | 0.017822 | 0.017831 | 0.016555 | -0.002769 | 0.011027 | -0.005730 | 0.022147 | 0.017518 | 0.020359 | 23.430 | No |
| rs7952436 | 11 | 67024534 | T/C | -0.136669 | 0.014889 | 0.015404 | 0.029136 | 0.036298 | 0.027368 | 0.021084 | 0.018042 | 0.015339 | 0.036002 | -0.042234 | 0.033614 | 84.258 | Yes |
| rs11049681 | 12 | 28661655 | G/A | -0.054792 | 0.008822 | 0.050591 | 0.017538 | -0.024439 | 0.016504 | -0.006458 | 0.010659 | -0.021073 | 0.021600 | 0.026429 | 0.020219 | 38.574 | Yes |
| rs7959830 | 12 | 66347368 | T/G | -0.065009 | 0.008671 | 0.012622 | 0.017417 | -0.001016 | 0.016030 | -0.000518 | 0.010690 | -0.037149 | 0.021574 | 0.031407 | 0.019682 | 56.209 | Yes |
| rs10748128 | 12 | 69827658 | T/G | 0.040045 | 0.008696 | 0.004144 | 0.017185 | -0.010979 | 0.016188 | 0.014642 | 0.010514 | -0.040537 | 0.021230 | 0.013879 | 0.019892 | 21.206 | No |

**Table S452:** Height $\rightarrow$ Morningness (74 SNPs, 30 at the stricter selection threshold) (continued)

| | | | | Exposure | | | | | | Outcome | | | | | | | |
|---|---|---|---|---|---|---|---|---|---|---|---|---|---|---|---|---|---|
| SNP | Chr | Position (bp) | EA/OA | $\hat{\gamma}_o$ | SE | $\hat{\gamma}_f$ | SE | $\hat{\gamma}_m$ | SE | $\hat{\beta}_o$ | SE | $\hat{\beta}_f$ | SE | $\hat{\beta}_m$ | SE | $F$ | Strict |
| rs2072593 | 12 | 93970026 | C/T | 0.056006 | 0.010114 | 0.004051 | 0.020202 | -0.018777 | 0.018881 | -0.012705 | 0.012241 | 0.039469 | 0.024843 | -0.013529 | 0.023122 | 30.664 | Yes |
| rs12829636 | 12 | 94639322 | G/A | 0.085904 | 0.018137 | -0.078389 | 0.035423 | -0.083420 | 0.033679 | -0.023822 | 0.022022 | 0.014580 | 0.043715 | 0.031167 | 0.041219 | 22.433 | No |
| rs10778161 | 12 | 102367384 | G/A | 0.045063 | 0.009394 | -0.016912 | 0.018761 | -0.019555 | 0.017279 | 0.003315 | 0.011592 | -0.028019 | 0.023376 | 0.025582 | 0.021324 | 23.011 | No |
| rs4942901 | 13 | 50548415 | T/C | 0.055032 | 0.009617 | -0.027043 | 0.019577 | 0.003686 | 0.017854 | 0.004390 | 0.011835 | -0.044266 | 0.024323 | 0.043840 | 0.022054 | 32.745 | Yes |
| rs2295164 | 14 | 92450384 | T/C | -0.047776 | 0.008496 | 0.041482 | 0.016798 | -0.001718 | 0.015497 | 0.014379 | 0.010526 | -0.052990 | 0.020964 | 0.030767 | 0.019113 | 31.622 | Yes |
| rs12592845 | 15 | 48684958 | T/C | -0.067784 | 0.014536 | 0.022943 | 0.028821 | 0.039249 | 0.026937 | 0.006655 | 0.017573 | -0.028086 | 0.035446 | 0.013267 | 0.032939 | 21.745 | No |
| rs35874463 | 15 | 67457698 | G/A | 0.080600 | 0.017213 | 0.001369 | 0.035040 | 0.012272 | 0.033075 | -0.017033 | 0.020806 | -0.032763 | 0.042904 | 0.046463 | 0.040298 | 21.926 | No |
| rs5742915 | 15 | 74336633 | C/T | 0.039501 | 0.008262 | -0.007920 | 0.016312 | -0.002092 | 0.015112 | -0.003821 | 0.010028 | 0.000624 | 0.020102 | 0.003008 | 0.018559 | 22.858 | No |
| rs4842838 | 15 | 84582124 | T/G | 0.056720 | 0.008263 | 0.015479 | 0.016357 | -0.026576 | 0.015346 | 0.016294 | 0.009998 | -0.005664 | 0.020159 | -0.025463 | 0.018826 | 47.119 | Yes |
| rs1516796 | 15 | 89353798 | A/C | 0.039288 | 0.008578 | -0.001272 | 0.016858 | -0.009328 | 0.015517 | -0.003736 | 0.010581 | -0.004475 | 0.020963 | 0.010895 | 0.019125 | 20.977 | No |
| rs28407189 | 15 | 89400680 | G/A | -0.138346 | 0.023735 | 0.047370 | 0.048157 | -0.080222 | 0.045666 | -0.018279 | 0.028687 | -0.007636 | 0.059487 | 0.052803 | 0.055961 | 33.975 | Yes |
| rs12148547 | 15 | 89446301 | A/G | -0.047538 | 0.009420 | 0.054422 | 0.018609 | -0.003463 | 0.017088 | 0.010765 | 0.011562 | -0.012875 | 0.023121 | -0.006276 | 0.021077 | 25.467 | No |
| rs2871865 | 15 | 99194896 | G/C | -0.075896 | 0.012901 | 0.012448 | 0.025747 | 0.012762 | 0.023822 | 0.019001 | 0.015627 | -0.028688 | 0.031551 | -0.011920 | 0.029128 | 34.609 | Yes |
| rs72755233 | 15 | 100692953 | A/G | -0.067792 | 0.012990 | 0.013854 | 0.025788 | -0.057035 | 0.024164 | -0.033199 | 0.015696 | 0.006301 | 0.031791 | 0.055456 | 0.029685 | 27.236 | No |
| rs78008686 | 16 | 71455088 | T/C | 0.096667 | 0.019265 | -0.143425 | 0.037455 | -0.004307 | 0.035298 | -0.000735 | 0.023355 | 0.062089 | 0.046113 | -0.052217 | 0.043208 | 25.178 | No |
| rs542939 | 17 | 27889986 | C/T | 0.046985 | 0.008690 | -0.024395 | 0.017121 | -0.006971 | 0.015956 | -0.001057 | 0.010514 | -0.006551 | 0.021157 | 0.008575 | 0.019588 | 29.233 | No |
| rs7405472 | 17 | 43222942 | C/G | -0.044347 | 0.009106 | 0.002892 | 0.018116 | 0.025140 | 0.016732 | 0.003538 | 0.011219 | -0.024003 | 0.022476 | 0.015284 | 0.020578 | 23.718 | No |
| rs9905385 | 17 | 59498250 | G/A | -0.063253 | 0.009021 | 0.017280 | 0.017817 | 0.008655 | 0.016324 | 0.002011 | 0.011119 | -0.011230 | 0.022131 | 0.003420 | 0.020110 | 49.165 | Yes |
| rs2854201 | 17 | 61947754 | A/G | 0.053546 | 0.009413 | -0.002523 | 0.018641 | -0.004038 | 0.017185 | 0.005539 | 0.011558 | -0.016767 | 0.023059 | 0.003454 | 0.021065 | 32.359 | Yes |
| rs35699973 | 18 | 20726731 | A/G | 0.059643 | 0.010361 | -0.014914 | 0.020965 | 0.038472 | 0.019123 | -0.010940 | 0.012650 | 0.006443 | 0.025837 | 0.011604 | 0.023471 | 33.137 | Yes |
| rs6054427 | 20 | 6635266 | A/G | -0.047730 | 0.008766 | 0.028634 | 0.017591 | -0.028130 | 0.016171 | -0.000277 | 0.010834 | 0.005263 | 0.021861 | -0.008388 | 0.019913 | 29.647 | No |
| rs143384 | 20 | 34025756 | G/A | 0.068549 | 0.008393 | 0.024968 | 0.016895 | 0.015584 | 0.015716 | 0.011420 | 0.010149 | -0.001452 | 0.020786 | -0.011443 | 0.019287 | 66.706 | Yes |
| rs3827339 | 22 | 33113688 | C/A | -0.052710 | 0.011359 | 0.030721 | 0.022258 | 0.022464 | 0.020529 | 0.019981 | 0.013917 | -0.002268 | 0.027619 | -0.033047 | 0.025305 | 21.533 | No |
| rs112004665 | 22 | 43637078 | T/C | -0.068016 | 0.013478 | 0.052076 | 0.026973 | 0.074933 | 0.024873 | -0.003819 | 0.016476 | 0.032782 | 0.033265 | -0.024302 | 0.030589 | 25.467 | No |

**Table S453:** Height $\rightarrow$ Myopia (74 SNPs, 30 at the stricter selection threshold)

| | | | | Exposure | | | | | | Outcome | | | | | | | |
|---|---|---|---|---|---|---|---|---|---|---|---|---|---|---|---|---|---|
| SNP | Chr | Position (bp) | EA/OA | $\hat{\gamma}_o$ | SE | $\hat{\gamma}_f$ | SE | $\hat{\gamma}_m$ | SE | $\hat{\beta}_o$ | SE | $\hat{\beta}_f$ | SE | $\hat{\beta}_m$ | SE | $F$ | Strict |
| rs721651 | 1 | 41563329 | C/A | -0.060690 | 0.010260 | 0.021075 | 0.020269 | 0.009006 | 0.018653 | 0.005757 | 0.009389 | -0.015933 | 0.016515 | -0.002226 | 0.014803 | 34.990 | Yes |
| rs945748 | 1 | 103483514 | T/C | -0.043491 | 0.008968 | 0.032649 | 0.017922 | 0.007728 | 0.016822 | -0.007621 | 0.008107 | 0.004400 | 0.014425 | 0.012463 | 0.013119 | 23.518 | No |
| rs61806196 | 1 | 119439951 | T/C | -0.108824 | 0.023418 | 0.122363 | 0.044189 | 0.012165 | 0.042512 | -0.008140 | 0.021607 | 0.003361 | 0.037286 | 0.002323 | 0.034335 | 21.595 | No |
| rs60077625 | 1 | 172098794 | A/G | 0.042251 | 0.009131 | 0.001804 | 0.017959 | -0.006785 | 0.016514 | 0.009863 | 0.008404 | 0.004728 | 0.014734 | -0.017997 | 0.013090 | 21.411 | No |
| rs12048049 | 1 | 218597297 | G/C | 0.048280 | 0.009447 | 0.001287 | 0.018748 | -0.017350 | 0.017264 | 0.005148 | 0.008667 | -0.007979 | 0.015139 | 0.003354 | 0.013525 | 26.118 | No |
| rs6720580 | 2 | 25270433 | C/T | 0.048594 | 0.008610 | -0.012745 | 0.017340 | -0.013117 | 0.015801 | -0.001781 | 0.007884 | -0.005183 | 0.014186 | 0.015679 | 0.012532 | 31.854 | Yes |
| rs3791679 | 2 | 56096892 | G/A | -0.072348 | 0.009832 | 0.016294 | 0.019742 | -0.021444 | 0.018310 | -0.015532 | 0.008762 | -0.004884 | 0.015680 | 0.013292 | 0.014335 | 54.146 | Yes |
| rs114707893 | 2 | 97566051 | T/C | -0.136710 | 0.026858 | 0.077278 | 0.052821 | 0.043739 | 0.049385 | 0.016190 | 0.023718 | -0.004334 | 0.041763 | -0.032746 | 0.038470 | 25.909 | No |
| rs921968 | 2 | 219272294 | T/G | 0.041795 | 0.008377 | -0.035530 | 0.016719 | 0.006683 | 0.015546 | -0.006724 | 0.007525 | 0.008025 | 0.013434 | 0.005022 | 0.012217 | 24.893 | No |
| rs55733211 | 2 | 220177603 | A/G | -0.156139 | 0.029340 | 0.085349 | 0.058089 | 0.045943 | 0.054644 | -0.047030 | 0.026745 | 0.110659 | 0.047558 | -0.036309 | 0.044204 | 28.321 | No |
| rs34855814 | 2 | 239795107 | T/C | -0.039908 | 0.008320 | 0.040431 | 0.016253 | 0.024668 | 0.015312 | 0.000338 | 0.007567 | -0.010595 | 0.013204 | 0.018546 | 0.012200 | 23.008 | No |
| rs2012641 | 3 | 37945154 | T/C | 0.054520 | 0.011421 | -0.023254 | 0.022455 | -0.060421 | 0.020938 | -0.008401 | 0.010344 | 0.015374 | 0.018112 | 0.005856 | 0.016490 | 22.788 | No |
| rs2564923 | 3 | 53103262 | G/A | -0.042782 | 0.008706 | 0.009493 | 0.017220 | 0.007710 | 0.015770 | 0.010137 | 0.007954 | -0.018513 | 0.013942 | -0.006722 | 0.012397 | 24.148 | No |
| rs6764764 | 3 | 134331167 | T/C | -0.041979 | 0.008785 | 0.006804 | 0.017523 | 0.036372 | 0.016148 | -0.005585 | 0.008052 | 0.024820 | 0.014274 | -0.007438 | 0.012795 | 22.834 | No |
| rs1344672 | 3 | 141125705 | G/C | 0.059563 | 0.008262 | 0.014313 | 0.016500 | 0.033567 | 0.015636 | 0.003581 | 0.007385 | 0.004595 | 0.013111 | -0.027294 | 0.012208 | 51.974 | Yes |
| rs764129 | 3 | 185547917 | T/C | 0.045099 | 0.008705 | -0.031237 | 0.017467 | -0.001044 | 0.015884 | 0.002120 | 0.007942 | -0.007583 | 0.014231 | 0.006123 | 0.012587 | 26.841 | No |
| rs13103931 | 4 | 17892400 | G/T | -0.073771 | 0.012267 | -0.018240 | 0.024278 | -0.002452 | 0.022291 | -0.009967 | 0.011350 | 0.004377 | 0.019583 | 0.020095 | 0.017620 | 36.166 | Yes |
| rs17720753 | 4 | 145578667 | C/T | 0.053938 | 0.008346 | -0.001731 | 0.016435 | 0.000215 | 0.015435 | -0.002717 | 0.007510 | 0.001079 | 0.013250 | 0.004178 | 0.012228 | 41.767 | Yes |
| rs35568075 | 4 | 172998242 | G/A | -0.040303 | 0.008647 | 0.017321 | 0.017268 | 0.055976 | 0.015902 | 0.007772 | 0.007905 | -0.010429 | 0.013982 | -0.004248 | 0.012597 | 21.724 | No |
| rs3846512 | 5 | 55022038 | C/T | -0.045433 | 0.008757 | 0.016547 | 0.017284 | 0.009777 | 0.015852 | 0.002901 | 0.007971 | 0.000685 | 0.014116 | -0.003102 | 0.012704 | 26.917 | No |
| rs4916664 | 5 | 88306561 | T/C | -0.043319 | 0.008566 | 0.013542 | 0.016923 | 0.014648 | 0.015502 | -0.000134 | 0.007859 | 0.007511 | 0.013720 | -0.004884 | 0.012091 | 25.574 | No |
| rs74528835 | 5 | 122028219 | G/A | -0.097937 | 0.021368 | 0.043307 | 0.042596 | 0.118188 | 0.041032 | -0.025664 | 0.019115 | 0.043388 | 0.034791 | -0.001500 | 0.032012 | 21.007 | No |
| rs56083751 | 5 | 131664638 | A/T | 0.039877 | 0.008583 | -0.001561 | 0.016903 | -0.003583 | 0.015535 | -0.010284 | 0.007929 | 0.001088 | 0.013810 | 0.015446 | 0.012304 | 21.586 | No |
| rs888678 | 5 | 134409321 | A/G | -0.039791 | 0.008438 | 0.025467 | 0.016690 | 0.008320 | 0.015667 | -0.000779 | 0.007598 | -0.006476 | 0.013450 | 0.012879 | 0.012510 | 22.238 | No |
| rs12198986 | 6 | 7720059 | A/G | 0.050642 | 0.008236 | -0.015788 | 0.016384 | 0.010015 | 0.015301 | 0.007069 | 0.007394 | 0.003058 | 0.013137 | -0.014814 | 0.012037 | 37.808 | Yes |

**Table S453:** Height → Myopia (74 SNPs, 30 at the stricter selection threshold) (continued)

| | | | | Exposure | | | | | | Outcome | | | | | | | |
|---|---|---|---|---|---|---|---|---|---|---|---|---|---|---|---|---|---|
| SNP | Chr | Position (bp) | EA/OA | $\hat{\gamma}_o$ | SE | $\hat{\gamma}_f$ | SE | $\hat{\gamma}_m$ | SE | $\hat{\beta}_o$ | SE | $\hat{\beta}_f$ | SE | $\hat{\beta}_m$ | SE | $F$ | Strict |
| rs41271299 | 6 | 19839415 | T/C | 0.118654 | 0.018661 | 0.001657 | 0.036630 | 0.023292 | 0.034846 | -0.023963 | 0.016854 | 0.066922 | 0.029486 | -0.019844 | 0.027301 | 40.429 | Yes |
| rs7766641 | 6 | 26184102 | A/G | -0.060900 | 0.009435 | -0.030328 | 0.018715 | 0.025731 | 0.017390 | 0.015882 | 0.008464 | -0.008118 | 0.015071 | -0.010044 | 0.013725 | 41.663 | Yes |
| rs2736171 | 6 | 31595487 | G/A | -0.044327 | 0.008623 | 0.034145 | 0.017312 | -0.026108 | 0.016122 | 0.000990 | 0.007816 | -0.014559 | 0.013947 | 0.003513 | 0.012662 | 26.425 | No |
| rs34942621 | 6 | 33646861 | T/C | -0.064512 | 0.012255 | 0.038371 | 0.024579 | 0.055010 | 0.022921 | 0.007403 | 0.010929 | -0.014815 | 0.019830 | -0.006636 | 0.018240 | 27.711 | No |
| rs2797964 | 6 | 34185755 | T/C | -0.092294 | 0.014724 | 0.031515 | 0.029688 | -0.030223 | 0.027123 | 0.005375 | 0.013194 | -0.011562 | 0.023627 | -0.007883 | 0.021091 | 39.291 | Yes |
| rs9401883 | 6 | 126797111 | G/A | 0.040676 | 0.008526 | -0.012483 | 0.017064 | 0.030332 | 0.015634 | 0.014534 | 0.007826 | -0.014645 | 0.013952 | -0.014501 | 0.012438 | 22.761 | No |
| rs6570507 | 6 | 142679572 | A/G | -0.051327 | 0.009060 | -0.051904 | 0.017839 | 0.035117 | 0.016768 | -0.003742 | 0.008069 | 0.000969 | 0.014245 | 0.005277 | 0.013150 | 32.095 | Yes |
| rs798497 | 7 | 2795957 | G/A | -0.050050 | 0.008864 | -0.022422 | 0.017634 | -0.003661 | 0.016585 | 0.004786 | 0.008006 | -0.008146 | 0.014019 | 0.002106 | 0.012959 | 31.882 | Yes |
| rs520161 | 7 | 28210660 | C/T | -0.051040 | 0.009084 | 0.008804 | 0.018014 | -0.009387 | 0.016961 | 0.009705 | 0.008142 | -0.002601 | 0.014564 | -0.018980 | 0.013405 | 31.569 | Yes |
| rs42041 | 7 | 92246744 | G/C | 0.068559 | 0.009616 | -0.010878 | 0.018930 | 0.004470 | 0.017741 | -0.014590 | 0.008646 | 0.025881 | 0.015181 | 0.011293 | 0.014109 | 50.832 | Yes |
| rs12056672 | 8 | 57177012 | A/G | 0.055769 | 0.010036 | -0.027666 | 0.019981 | 0.011443 | 0.018384 | 0.005917 | 0.009103 | 0.013815 | 0.016202 | -0.023471 | 0.014573 | 30.879 | Yes |
| rs17212354 | 8 | 74097990 | C/T | -0.056936 | 0.012416 | 0.048250 | 0.024248 | 0.056857 | 0.022805 | -0.010802 | 0.011252 | 0.017620 | 0.019866 | 0.007120 | 0.018310 | 21.029 | No |
| rs6470764 | 8 | 130725665 | T/C | -0.053513 | 0.010193 | 0.007093 | 0.020210 | 0.000017 | 0.018917 | -0.008902 | 0.009166 | 0.028421 | 0.016399 | -0.016209 | 0.015220 | 27.562 | No |
| rs733254 | 8 | 135638632 | A/C | -0.046067 | 0.009118 | 0.014804 | 0.018248 | 0.024046 | 0.017110 | 0.005794 | 0.008166 | -0.018912 | 0.014630 | 0.007755 | 0.013426 | 25.526 | No |
| rs11144688 | 9 | 78542286 | A/G | -0.064769 | 0.012761 | 0.015153 | 0.024969 | 0.008357 | 0.023520 | 0.006697 | 0.011370 | 0.013745 | 0.019942 | -0.028905 | 0.018393 | 25.761 | No |
| rs2274692 | 9 | 98224360 | G/C | 0.050500 | 0.008903 | 0.012802 | 0.017848 | -0.029045 | 0.016300 | 0.016097 | 0.008123 | -0.024489 | 0.014482 | -0.005229 | 0.012897 | 32.174 | Yes |
| rs7856267 | 9 | 99131139 | C/T | 0.059198 | 0.010707 | -0.025504 | 0.020968 | 0.000653 | 0.019514 | 0.005913 | 0.009739 | -0.002259 | 0.017082 | -0.008049 | 0.015535 | 30.569 | Yes |
| rs12156470 | 9 | 119150166 | G/T | 0.048958 | 0.010494 | -0.072819 | 0.020528 | -0.007287 | 0.019177 | 0.009536 | 0.009637 | -0.011930 | 0.016847 | -0.005251 | 0.015280 | 21.765 | No |
| rs7466269 | 9 | 133464084 | G/A | -0.043940 | 0.008575 | -0.008515 | 0.017133 | 0.030863 | 0.016120 | 0.009413 | 0.007720 | -0.018479 | 0.013806 | 0.000955 | 0.012692 | 26.257 | No |
| rs7092536 | 10 | 81131332 | C/A | -0.043210 | 0.008685 | 0.026210 | 0.017191 | -0.004988 | 0.015697 | 0.006987 | 0.007937 | -0.002927 | 0.013922 | -0.013764 | 0.012378 | 24.753 | No |
| rs10883103 | 10 | 100220280 | G/A | -0.043356 | 0.008957 | 0.053694 | 0.017822 | 0.017831 | 0.016555 | 0.003645 | 0.008175 | -0.003238 | 0.014246 | -0.007914 | 0.013037 | 23.430 | No |
| rs7952436 | 11 | 67024534 | T/C | -0.136669 | 0.014889 | 0.015404 | 0.029136 | 0.036298 | 0.027368 | -0.026745 | 0.013218 | 0.043853 | 0.023291 | 0.012244 | 0.021599 | 84.258 | Yes |
| rs11049681 | 12 | 28661655 | G/A | -0.054792 | 0.008822 | 0.050591 | 0.017538 | -0.024439 | 0.016504 | 0.010378 | 0.007860 | 0.011352 | 0.014184 | -0.019732 | 0.012996 | 38.574 | Yes |
| rs7959830 | 12 | 66347368 | T/G | -0.065009 | 0.008671 | 0.012622 | 0.017417 | -0.001016 | 0.016030 | 0.006101 | 0.008001 | 0.000775 | 0.014224 | -0.007958 | 0.012723 | 56.209 | Yes |
| rs10748128 | 12 | 69827658 | T/G | 0.040045 | 0.008696 | 0.004144 | 0.017185 | -0.010979 | 0.016188 | 0.003299 | 0.007860 | -0.015770 | 0.013962 | 0.012023 | 0.012896 | 21.206 | No |

**Table S453:** Height $\rightarrow$ Myopia (74 SNPs, 30 at the stricter selection threshold) (continued)

| | | | | Exposure | | | | | | Outcome | | | | | | | |
|---|---|---|---|---|---|---|---|---|---|---|---|---|---|---|---|---|---|
| SNP | Chr | Position (bp) | EA/OA | $\hat{\gamma}_o$ | SE | $\hat{\gamma}_f$ | SE | $\hat{\gamma}_m$ | SE | $\hat{\beta}_o$ | SE | $\hat{\beta}_f$ | SE | $\hat{\beta}_m$ | SE | $F$ | Strict |
| rs2072593 | 12 | 93970026 | C/T | 0.056006 | 0.010114 | 0.004051 | 0.020202 | -0.018777 | 0.018881 | 0.004774 | 0.009134 | -0.005207 | 0.016291 | -0.002379 | 0.014856 | 30.664 | Yes |
| rs12829636 | 12 | 94639322 | G/A | 0.085904 | 0.018137 | -0.078389 | 0.035423 | -0.083420 | 0.033679 | -0.008268 | 0.016415 | 0.001331 | 0.028875 | 0.014468 | 0.026999 | 22.433 | No |
| rs10778161 | 12 | 102367384 | G/A | 0.045063 | 0.009394 | -0.016912 | 0.018761 | -0.019555 | 0.017279 | -0.013237 | 0.008641 | -0.004314 | 0.015306 | 0.028252 | 0.013717 | 23.011 | No |
| rs4942901 | 13 | 50548415 | T/C | 0.055032 | 0.009617 | -0.027043 | 0.019577 | 0.003686 | 0.017854 | -0.003215 | 0.008806 | -0.000203 | 0.015832 | 0.008339 | 0.014017 | 32.745 | Yes |
| rs2295164 | 14 | 92450384 | T/C | -0.047776 | 0.008496 | 0.041482 | 0.016798 | -0.001718 | 0.015497 | -0.005927 | 0.007824 | 0.009623 | 0.013740 | 0.000830 | 0.012290 | 31.622 | Yes |
| rs12592845 | 15 | 48684958 | T/C | -0.067784 | 0.014536 | 0.022943 | 0.028821 | 0.039249 | 0.026937 | 0.010125 | 0.013081 | -0.017597 | 0.023163 | 0.013511 | 0.021281 | 21.745 | No |
| rs35874463 | 15 | 67457698 | G/A | 0.080600 | 0.017213 | 0.001369 | 0.035040 | 0.012272 | 0.033075 | 0.006475 | 0.015446 | -0.043887 | 0.027503 | 0.027994 | 0.025578 | 21.926 | No |
| rs5742915 | 15 | 74336633 | C/T | 0.039501 | 0.008262 | -0.007920 | 0.016312 | -0.002092 | 0.015112 | -0.016174 | 0.007425 | 0.008690 | 0.013090 | 0.020982 | 0.011901 | 22.858 | No |
| rs4842838 | 15 | 84582124 | T/G | 0.056720 | 0.008263 | 0.015479 | 0.016357 | -0.026576 | 0.015346 | -0.002043 | 0.007415 | 0.009588 | 0.013125 | -0.005053 | 0.012039 | 47.119 | Yes |
| rs1516796 | 15 | 89353798 | A/C | 0.039288 | 0.008578 | -0.001272 | 0.016858 | -0.009328 | 0.015517 | 0.007172 | 0.007822 | 0.008134 | 0.013569 | -0.020749 | 0.012267 | 20.977 | No |
| rs28407189 | 15 | 89400680 | G/A | -0.138346 | 0.023735 | 0.047370 | 0.048157 | -0.080222 | 0.045666 | -0.000022 | 0.021272 | -0.024952 | 0.038522 | 0.014560 | 0.036470 | 33.975 | Yes |
| rs12148547 | 15 | 89446301 | A/G | -0.047538 | 0.009420 | 0.054422 | 0.018609 | -0.003463 | 0.017088 | 0.009891 | 0.008530 | -0.023504 | 0.015208 | 0.003837 | 0.013501 | 25.467 | No |
| rs2871865 | 15 | 99194896 | G/C | -0.075896 | 0.012901 | 0.012448 | 0.025747 | 0.012762 | 0.023822 | -0.013455 | 0.011640 | 0.013452 | 0.020692 | 0.017049 | 0.018978 | 34.609 | Yes |
| rs72755233 | 15 | 100692953 | A/G | -0.067792 | 0.012990 | 0.013854 | 0.025788 | -0.057035 | 0.024164 | -0.011637 | 0.011723 | -0.003445 | 0.020718 | 0.021727 | 0.019176 | 27.236 | No |
| rs78008686 | 16 | 71455088 | T/C | 0.096667 | 0.019265 | -0.143425 | 0.037455 | -0.004307 | 0.035298 | -0.017634 | 0.017483 | 0.002513 | 0.030123 | 0.035723 | 0.027864 | 25.178 | No |
| rs542939 | 17 | 27889986 | C/T | 0.046985 | 0.008690 | -0.024395 | 0.017121 | -0.006971 | 0.015956 | 0.006700 | 0.007756 | -0.013019 | 0.013859 | -0.004326 | 0.012631 | 29.233 | No |
| rs7405472 | 17 | 43222942 | C/G | -0.044347 | 0.009106 | 0.002892 | 0.018116 | 0.025140 | 0.016732 | 0.002059 | 0.008292 | -0.005571 | 0.014680 | -0.000351 | 0.013290 | 23.718 | No |
| rs9905385 | 17 | 59498250 | G/A | -0.063253 | 0.009021 | 0.017280 | 0.017817 | 0.008655 | 0.016324 | 0.026657 | 0.008311 | -0.028481 | 0.014563 | -0.012822 | 0.012940 | 49.165 | Yes |
| rs2854201 | 17 | 61947754 | A/G | 0.053546 | 0.009413 | -0.002523 | 0.018641 | -0.004038 | 0.017185 | -0.015036 | 0.008582 | 0.012402 | 0.014926 | 0.018763 | 0.013502 | 32.359 | Yes |
| rs35699973 | 18 | 20726731 | A/G | 0.059643 | 0.010361 | -0.014914 | 0.020965 | 0.038472 | 0.019123 | -0.010869 | 0.009527 | 0.014926 | 0.016812 | 0.007737 | 0.014911 | 33.137 | Yes |
| rs6054427 | 20 | 6635266 | A/G | -0.047730 | 0.008766 | 0.028634 | 0.017591 | -0.028130 | 0.016171 | -0.009386 | 0.008053 | 0.016939 | 0.014276 | -0.000084 | 0.012744 | 29.647 | No |
| rs143384 | 20 | 34025756 | G/A | 0.068549 | 0.008393 | 0.024968 | 0.016895 | 0.015584 | 0.015716 | 0.006744 | 0.007541 | 0.008379 | 0.013407 | -0.013581 | 0.012313 | 66.706 | Yes |
| rs3827339 | 22 | 33113688 | C/A | -0.052710 | 0.011359 | 0.030721 | 0.022258 | 0.022464 | 0.020529 | 0.007220 | 0.010562 | -0.004097 | 0.018365 | -0.001764 | 0.016303 | 21.533 | No |
| rs112004665 | 22 | 43637078 | T/C | -0.068016 | 0.013478 | 0.052076 | 0.026973 | 0.074933 | 0.024873 | 0.000125 | 0.012303 | 0.027464 | 0.021845 | -0.028535 | 0.019757 | 25.467 | No |

**Table S454:** Height $\rightarrow$ Neuroticism (74 SNPs, 30 at the stricter selection threshold)

| | | | | Exposure | | | | | | Outcome | | | | | | | |
|---|---|---|---|---|---|---|---|---|---|---|---|---|---|---|---|---|---|
| SNP | Chr | Position (bp) | EA/OA | $\hat{\gamma}_o$ | SE | $\hat{\gamma}_f$ | SE | $\hat{\gamma}_m$ | SE | $\hat{\beta}_o$ | SE | $\hat{\beta}_f$ | SE | $\hat{\beta}_m$ | SE | $F$ | Strict |
| rs721651 | 1 | 41563329 | C/A | -0.060690 | 0.010260 | 0.021075 | 0.020269 | 0.009006 | 0.018653 | -0.002560 | 0.013774 | -0.000531 | 0.027482 | 0.011730 | 0.024974 | 34.990 | Yes |
| rs945748 | 1 | 103483514 | T/C | -0.043491 | 0.008968 | 0.032649 | 0.017922 | 0.007728 | 0.016822 | 0.006900 | 0.011991 | -0.005260 | 0.023980 | -0.003417 | 0.022380 | 23.518 | No |
| rs61806196 | 1 | 119439951 | T/C | -0.108824 | 0.023418 | 0.122363 | 0.044189 | 0.012165 | 0.042512 | -0.034777 | 0.031158 | -0.019569 | 0.059298 | 0.072097 | 0.056798 | 21.595 | No |
| rs60077625 | 1 | 172098794 | A/G | 0.042251 | 0.009131 | 0.001804 | 0.017959 | -0.006785 | 0.016514 | -0.007615 | 0.012489 | 0.024141 | 0.024570 | -0.003590 | 0.022217 | 21.411 | No |
| rs12048049 | 1 | 218597297 | G/C | 0.048280 | 0.009447 | 0.001287 | 0.018748 | -0.017350 | 0.017264 | -0.013802 | 0.012764 | 0.022179 | 0.025363 | 0.010909 | 0.023087 | 26.118 | No |
| rs6720580 | 2 | 25270433 | C/T | 0.048594 | 0.008610 | -0.012745 | 0.017340 | -0.013117 | 0.015801 | -0.016210 | 0.011778 | 0.046896 | 0.023537 | -0.022128 | 0.021198 | 31.854 | Yes |
| rs3791679 | 2 | 56096892 | G/A | -0.072348 | 0.009832 | 0.016294 | 0.019742 | -0.021444 | 0.018310 | 0.001083 | 0.013089 | 0.017069 | 0.026469 | -0.011464 | 0.024457 | 54.146 | Yes |
| rs114707893 | 2 | 97566051 | T/C | -0.136710 | 0.026858 | 0.077278 | 0.052821 | 0.043739 | 0.049385 | 0.005614 | 0.036175 | -0.082857 | 0.069780 | 0.102088 | 0.065048 | 25.909 | No |
| rs921968 | 2 | 219272294 | T/G | 0.041795 | 0.008377 | -0.035530 | 0.016719 | 0.006683 | 0.015546 | -0.003785 | 0.011159 | -0.005743 | 0.022461 | 0.019491 | 0.020723 | 24.893 | No |
| rs55733211 | 2 | 220177603 | A/G | -0.156139 | 0.029340 | 0.085349 | 0.058089 | 0.045943 | 0.054644 | -0.012384 | 0.039250 | -0.086992 | 0.078385 | 0.115165 | 0.072655 | 28.321 | No |
| rs34855814 | 2 | 239795107 | T/C | -0.039908 | 0.008320 | 0.040431 | 0.016253 | 0.024668 | 0.015312 | -0.003156 | 0.011097 | 0.027675 | 0.021815 | -0.021840 | 0.020360 | 23.008 | No |
| rs2012641 | 3 | 37945154 | T/C | 0.054520 | 0.011421 | -0.023254 | 0.022455 | -0.060421 | 0.020938 | 0.002648 | 0.015351 | -0.027330 | 0.030383 | 0.011574 | 0.027914 | 22.788 | No |
| rs2564923 | 3 | 53103262 | G/A | -0.042782 | 0.008706 | 0.009493 | 0.017220 | 0.007710 | 0.015770 | 0.014325 | 0.011789 | -0.029705 | 0.023225 | 0.002913 | 0.021042 | 24.148 | No |
| rs6764764 | 3 | 134331167 | T/C | -0.041979 | 0.008785 | 0.006804 | 0.017523 | 0.036372 | 0.016148 | -0.005465 | 0.011939 | -0.001914 | 0.023670 | 0.001651 | 0.021569 | 22.834 | No |
| rs1344672 | 3 | 141125705 | G/C | 0.059563 | 0.008262 | 0.014313 | 0.016500 | 0.033567 | 0.015636 | 0.007842 | 0.010990 | 0.008591 | 0.022163 | -0.031712 | 0.020866 | 51.974 | Yes |
| rs764129 | 3 | 185547917 | T/C | 0.045099 | 0.008705 | -0.031237 | 0.017467 | -0.001044 | 0.015884 | -0.003969 | 0.011898 | -0.006807 | 0.023729 | 0.024818 | 0.021322 | 26.841 | No |
| rs13103931 | 4 | 17892400 | G/T | -0.073771 | 0.012267 | -0.018240 | 0.024278 | -0.002452 | 0.022291 | 0.000467 | 0.016561 | 0.023995 | 0.032739 | -0.013038 | 0.029939 | 36.166 | Yes |
| rs17720753 | 4 | 145578667 | C/T | 0.053938 | 0.008346 | -0.001731 | 0.016435 | 0.000215 | 0.015435 | -0.005235 | 0.011119 | 0.010708 | 0.022139 | -0.008151 | 0.020652 | 41.767 | Yes |
| rs35568075 | 4 | 172998242 | G/A | -0.040303 | 0.008647 | 0.017321 | 0.017268 | 0.055976 | 0.015902 | -0.004502 | 0.011754 | -0.023642 | 0.023440 | 0.040830 | 0.021346 | 21.724 | No |
| rs3846512 | 5 | 55022038 | C/T | -0.045433 | 0.008757 | 0.016547 | 0.017284 | 0.009777 | 0.015852 | 0.008897 | 0.011890 | 0.020383 | 0.023468 | -0.032415 | 0.021252 | 26.917 | No |
| rs4916664 | 5 | 88306561 | T/C | -0.043319 | 0.008566 | 0.013542 | 0.016923 | 0.014648 | 0.015502 | -0.010462 | 0.011633 | -0.006972 | 0.022910 | 0.029172 | 0.020750 | 25.574 | No |
| rs74528835 | 5 | 122028219 | G/A | -0.097937 | 0.021368 | 0.043307 | 0.042596 | 0.118188 | 0.041032 | -0.004311 | 0.028442 | 0.018965 | 0.058180 | -0.014161 | 0.055571 | 21.007 | No |
| rs56083751 | 5 | 131664638 | A/T | 0.039877 | 0.008583 | -0.001561 | 0.016903 | -0.003583 | 0.015535 | 0.024722 | 0.011679 | -0.013925 | 0.022940 | -0.030911 | 0.020782 | 21.586 | No |
| rs888678 | 5 | 134409321 | A/G | -0.039791 | 0.008438 | 0.025467 | 0.016690 | 0.008320 | 0.015667 | 0.004519 | 0.011211 | -0.034495 | 0.022329 | 0.021327 | 0.020865 | 22.238 | No |
| rs12198986 | 6 | 7720059 | A/G | 0.050642 | 0.008236 | -0.015788 | 0.016384 | 0.010015 | 0.015301 | -0.006380 | 0.010963 | -0.012438 | 0.022025 | 0.029009 | 0.020434 | 37.808 | Yes |

**Table S454:** Height $\rightarrow$ Neuroticism (74 SNPs, 30 at the stricter selection threshold) (continued)

| | | | | Exposure | | | | | | Outcome | | | | | | | |
|---|---|---|---|---|---|---|---|---|---|---|---|---|---|---|---|---|---|
| SNP | Chr | Position (bp) | EA/OA | $\hat{\gamma}_o$ | SE | $\hat{\gamma}_f$ | SE | $\hat{\gamma}_m$ | SE | $\hat{\beta}_o$ | SE | $\hat{\beta}_f$ | SE | $\hat{\beta}_m$ | SE | $F$ | Strict |
| rs41271299 | 6 | 19839415 | T/C | 0.118654 | 0.018661 | 0.001657 | 0.036630 | 0.023292 | 0.034846 | -0.016025 | 0.024682 | 0.011973 | 0.048673 | 0.011743 | 0.045835 | 40.429 | Yes |
| rs7766641 | 6 | 26184102 | A/G | -0.060900 | 0.009435 | -0.030328 | 0.018715 | 0.025731 | 0.017390 | -0.001512 | 0.012582 | -0.010486 | 0.025149 | 0.020066 | 0.023312 | 41.663 | Yes |
| rs2736171 | 6 | 31595487 | G/A | -0.044327 | 0.008623 | 0.034145 | 0.017312 | -0.026108 | 0.016122 | -0.004846 | 0.011592 | 0.015598 | 0.023332 | 0.015263 | 0.021541 | 26.425 | No |
| rs34942621 | 6 | 33646861 | T/C | -0.064512 | 0.012255 | 0.038371 | 0.024579 | 0.055010 | 0.022921 | 0.001475 | 0.016274 | 0.050158 | 0.032885 | -0.021924 | 0.030350 | 27.711 | No |
| rs2797964 | 6 | 34185755 | T/C | -0.092294 | 0.014724 | 0.031515 | 0.029688 | -0.030223 | 0.027123 | -0.010739 | 0.019631 | -0.066090 | 0.039667 | 0.080020 | 0.035988 | 39.291 | Yes |
| rs9401883 | 6 | 126797111 | G/A | 0.040676 | 0.008526 | -0.012483 | 0.017064 | 0.030332 | 0.015634 | -0.019561 | 0.011667 | 0.001112 | 0.023144 | 0.015031 | 0.020940 | 22.761 | No |
| rs6570507 | 6 | 142679572 | A/G | -0.051327 | 0.009060 | -0.051904 | 0.017839 | 0.035117 | 0.016768 | -0.006494 | 0.012068 | 0.001587 | 0.023978 | 0.011643 | 0.022356 | 32.095 | Yes |
| rs798497 | 7 | 2795957 | G/A | -0.050050 | 0.008864 | -0.022422 | 0.017634 | -0.003661 | 0.016585 | -0.028343 | 0.011848 | 0.027615 | 0.023620 | 0.019184 | 0.022089 | 31.882 | Yes |
| rs520161 | 7 | 28210660 | C/T | -0.051040 | 0.009084 | 0.008804 | 0.018014 | -0.009387 | 0.016961 | -0.012231 | 0.012064 | 0.038801 | 0.024253 | -0.022950 | 0.022599 | 31.569 | Yes |
| rs42041 | 7 | 92246744 | G/C | 0.068559 | 0.009616 | -0.010878 | 0.018930 | 0.004470 | 0.017741 | 0.017890 | 0.012803 | 0.020912 | 0.025328 | -0.059011 | 0.023556 | 50.832 | Yes |
| rs12056672 | 8 | 57177012 | A/G | 0.055769 | 0.010036 | -0.027666 | 0.019981 | 0.011443 | 0.018384 | -0.014710 | 0.013545 | -0.019320 | 0.027029 | 0.040937 | 0.024704 | 30.879 | Yes |
| rs17212354 | 8 | 74097990 | C/T | -0.056936 | 0.012416 | 0.048250 | 0.024248 | 0.056857 | 0.022805 | -0.000952 | 0.016677 | -0.023695 | 0.032791 | 0.009882 | 0.030545 | 21.029 | No |
| rs6470764 | 8 | 130725665 | T/C | -0.053513 | 0.010193 | 0.007093 | 0.020210 | 0.000017 | 0.018917 | 0.003566 | 0.013594 | 0.026902 | 0.027032 | -0.026371 | 0.025142 | 27.562 | No |
| rs733254 | 8 | 135638632 | A/C | -0.046067 | 0.009118 | 0.014804 | 0.018248 | 0.024046 | 0.017110 | -0.015673 | 0.012142 | 0.009222 | 0.024414 | 0.015530 | 0.022749 | 25.526 | No |
| rs11144688 | 9 | 78542286 | A/G | -0.064769 | 0.012761 | 0.015153 | 0.024969 | 0.008357 | 0.023520 | 0.008953 | 0.016976 | -0.008250 | 0.033782 | -0.022806 | 0.031790 | 25.761 | No |
| rs2274692 | 9 | 98224360 | G/C | 0.050500 | 0.008903 | 0.012802 | 0.017848 | -0.029045 | 0.016300 | 0.012078 | 0.012099 | 0.013759 | 0.024198 | -0.027720 | 0.021880 | 32.174 | Yes |
| rs7856267 | 9 | 99131139 | C/T | 0.059198 | 0.010707 | -0.025504 | 0.020968 | 0.000653 | 0.019514 | 0.020439 | 0.014465 | -0.053584 | 0.028339 | 0.019870 | 0.026122 | 30.569 | Yes |
| rs12156470 | 9 | 119150166 | G/T | 0.048958 | 0.010494 | -0.072819 | 0.020528 | -0.007287 | 0.019177 | 0.014675 | 0.014174 | -0.009961 | 0.027727 | -0.022525 | 0.025657 | 21.765 | No |
| rs7466269 | 9 | 133464084 | G/A | -0.043940 | 0.008575 | -0.008515 | 0.017133 | 0.030863 | 0.016120 | -0.010833 | 0.011422 | 0.009772 | 0.022961 | 0.014146 | 0.021476 | 26.257 | No |
| rs7092536 | 10 | 81131332 | C/A | -0.043210 | 0.008685 | 0.026210 | 0.017191 | -0.004988 | 0.015697 | 0.005700 | 0.011793 | 0.011931 | 0.023212 | -0.025599 | 0.020968 | 24.753 | No |
| rs10883103 | 10 | 100220280 | G/A | -0.043356 | 0.008957 | 0.053694 | 0.017822 | 0.017831 | 0.016555 | 0.002545 | 0.012117 | -0.032342 | 0.024040 | 0.026688 | 0.022080 | 23.430 | No |
| rs7952436 | 11 | 67024534 | T/C | -0.136669 | 0.014889 | 0.015404 | 0.029136 | 0.036298 | 0.027368 | -0.028938 | 0.019963 | 0.011766 | 0.039101 | 0.063693 | 0.036724 | 84.258 | Yes |
| rs11049681 | 12 | 28661655 | G/A | -0.054792 | 0.008822 | 0.050591 | 0.017538 | -0.024439 | 0.016504 | 0.022894 | 0.011755 | 0.014502 | 0.023363 | -0.052980 | 0.021778 | 38.574 | Yes |
| rs7959830 | 12 | 66347368 | T/G | -0.065009 | 0.008671 | 0.012622 | 0.017417 | -0.001016 | 0.016030 | -0.009348 | 0.011786 | 0.050087 | 0.023632 | -0.023180 | 0.021511 | 56.209 | Yes |
| rs10748128 | 12 | 69827658 | T/G | 0.040045 | 0.008696 | 0.004144 | 0.017185 | -0.010979 | 0.016188 | -0.015533 | 0.011571 | 0.000304 | 0.023103 | 0.034106 | 0.021592 | 21.206 | No |

**Table S454:** Height $\rightarrow$ Neuroticism (74 SNPs, 30 at the stricter selection threshold) (continued)

| | | | | Exposure | | | | | | Outcome | | | | | | | |
|---|---|---|---|---|---|---|---|---|---|---|---|---|---|---|---|---|---|
| SNP | Chr | Position (bp) | EA/OA | $\hat{\gamma}_o$ | SE | $\hat{\gamma}_f$ | SE | $\hat{\gamma}_m$ | SE | $\hat{\beta}_o$ | SE | $\hat{\beta}_f$ | SE | $\hat{\beta}_m$ | SE | $F$ | Strict |
| rs2072593 | 12 | 93970026 | C/T | 0.056006 | 0.010114 | 0.004051 | 0.020202 | -0.018777 | 0.018881 | 0.005760 | 0.013521 | 0.029764 | 0.027074 | -0.047344 | 0.025183 | 30.664 | Yes |
| rs12829636 | 12 | 94639322 | G/A | 0.085904 | 0.018137 | -0.078389 | 0.035423 | -0.083420 | 0.033679 | -0.030611 | 0.024206 | 0.019982 | 0.047404 | 0.053721 | 0.044529 | 22.433 | No |
| rs10778161 | 12 | 102367384 | G/A | 0.045063 | 0.009394 | -0.016912 | 0.018761 | -0.019555 | 0.017279 | 0.003449 | 0.012787 | 0.000421 | 0.025603 | -0.006971 | 0.023322 | 23.011 | No |
| rs4942901 | 13 | 50548415 | T/C | 0.055032 | 0.009617 | -0.027043 | 0.019577 | 0.003686 | 0.017854 | 0.001377 | 0.013048 | -0.015118 | 0.026660 | 0.013829 | 0.024137 | 32.745 | Yes |
| rs2295164 | 14 | 92450384 | T/C | -0.047776 | 0.008496 | 0.041482 | 0.016798 | -0.001718 | 0.015497 | 0.010849 | 0.011626 | -0.016459 | 0.022821 | -0.005434 | 0.020779 | 31.622 | Yes |
| rs12592845 | 15 | 48684958 | T/C | -0.067784 | 0.014536 | 0.022943 | 0.028821 | 0.039249 | 0.026937 | 0.021393 | 0.019420 | -0.023622 | 0.038563 | -0.021859 | 0.035836 | 21.745 | No |
| rs35874463 | 15 | 67457698 | G/A | 0.080600 | 0.017213 | 0.001369 | 0.035040 | 0.012272 | 0.033075 | -0.023988 | 0.022975 | -0.013187 | 0.046878 | 0.048865 | 0.043917 | 21.926 | No |
| rs5742915 | 15 | 74336633 | C/T | 0.039501 | 0.008262 | -0.007920 | 0.016312 | -0.002092 | 0.015112 | 0.006540 | 0.011059 | -0.023151 | 0.021869 | 0.008414 | 0.020160 | 22.858 | No |
| rs4842838 | 15 | 84582124 | T/G | 0.056720 | 0.008263 | 0.015479 | 0.016357 | -0.026576 | 0.015346 | 0.008097 | 0.011031 | 0.021519 | 0.021941 | -0.038839 | 0.020413 | 47.119 | Yes |
| rs1516796 | 15 | 89353798 | A/C | 0.039288 | 0.008578 | -0.001272 | 0.016858 | -0.009328 | 0.015517 | -0.010969 | 0.011662 | 0.010282 | 0.022908 | 0.014234 | 0.020889 | 20.977 | No |
| rs28407189 | 15 | 89400680 | G/A | -0.138346 | 0.023735 | 0.047370 | 0.048157 | -0.080222 | 0.045666 | -0.024511 | 0.031753 | -0.081841 | 0.064480 | 0.122230 | 0.060439 | 33.975 | Yes |
| rs12148547 | 15 | 89446301 | A/G | -0.047538 | 0.009420 | 0.054422 | 0.018609 | -0.003463 | 0.017088 | -0.008473 | 0.012731 | -0.021587 | 0.025298 | 0.034257 | 0.023091 | 25.467 | No |
| rs2871865 | 15 | 99194896 | G/C | -0.075896 | 0.012901 | 0.012448 | 0.025747 | 0.012762 | 0.023822 | 0.007173 | 0.017170 | -0.019448 | 0.034177 | 0.007812 | 0.031367 | 34.609 | Yes |
| rs72755233 | 15 | 100692953 | A/G | -0.067792 | 0.012990 | 0.013854 | 0.025788 | -0.057035 | 0.024164 | -0.004357 | 0.017280 | 0.017304 | 0.034534 | 0.009548 | 0.032300 | 27.236 | No |
| rs78008686 | 16 | 71455088 | T/C | 0.096667 | 0.019265 | -0.143425 | 0.037455 | -0.004307 | 0.035298 | 0.002976 | 0.025752 | -0.055911 | 0.049923 | 0.072757 | 0.047053 | 25.178 | No |
| rs542939 | 17 | 27889986 | C/T | 0.046985 | 0.008690 | -0.024395 | 0.017121 | -0.006971 | 0.015956 | 0.013332 | 0.011582 | -0.030818 | 0.023088 | -0.000135 | 0.021270 | 29.233 | No |
| rs7405472 | 17 | 43222942 | C/G | -0.044347 | 0.009106 | 0.002892 | 0.018116 | 0.025140 | 0.016732 | 0.005971 | 0.012346 | -0.007795 | 0.024566 | -0.001048 | 0.022436 | 23.718 | No |
| rs9905385 | 17 | 59498250 | G/A | -0.063253 | 0.009021 | 0.017280 | 0.017817 | 0.008655 | 0.016324 | 0.014116 | 0.012274 | -0.059748 | 0.024247 | 0.032662 | 0.021896 | 49.165 | Yes |
| rs2854201 | 17 | 61947754 | A/G | 0.053546 | 0.009413 | -0.002523 | 0.018641 | -0.004038 | 0.017185 | -0.001206 | 0.012754 | 0.041115 | 0.025070 | -0.037000 | 0.022776 | 32.359 | Yes |
| rs35699973 | 18 | 20726731 | A/G | 0.059643 | 0.010361 | -0.014914 | 0.020965 | 0.038472 | 0.019123 | -0.010092 | 0.013952 | -0.017109 | 0.028195 | 0.044822 | 0.025428 | 33.137 | Yes |
| rs6054427 | 20 | 6635266 | A/G | -0.047730 | 0.008766 | 0.028634 | 0.017591 | -0.028130 | 0.016171 | -0.010237 | 0.011941 | 0.015266 | 0.023781 | 0.011343 | 0.021628 | 29.647 | No |
| rs143384 | 20 | 34025756 | G/A | 0.068549 | 0.008393 | 0.024968 | 0.016895 | 0.015584 | 0.015716 | 0.014015 | 0.011189 | 0.005223 | 0.022580 | -0.032278 | 0.020955 | 66.706 | Yes |
| rs3827339 | 22 | 33113688 | C/A | -0.052710 | 0.011359 | 0.030721 | 0.022258 | 0.022464 | 0.020529 | 0.005261 | 0.015387 | -0.022462 | 0.030119 | 0.004903 | 0.027516 | 21.533 | No |
| rs112004665 | 22 | 43637078 | T/C | -0.068016 | 0.013478 | 0.052076 | 0.026973 | 0.074933 | 0.024873 | -0.037469 | 0.018174 | -0.002501 | 0.036470 | 0.065587 | 0.033446 | 25.467 | No |

**Table S455:** Height $\rightarrow$ Non-HDL cholesterol (74 SNPs, 30 at the stricter selection threshold)

| | | | | Exposure | | | | | | Outcome | | | | | | | |
|---|---|---|---|---|---|---|---|---|---|---|---|---|---|---|---|---|---|
| SNP | Chr | Position (bp) | EA/OA | $\hat{\gamma}_o$ | SE | $\hat{\gamma}_f$ | SE | $\hat{\gamma}_m$ | SE | $\hat{\beta}_o$ | SE | $\hat{\beta}_f$ | SE | $\hat{\beta}_m$ | SE | $F$ | Strict |
| rs721651 | 1 | 41563329 | C/A | -0.060690 | 0.010260 | 0.021075 | 0.020269 | 0.009006 | 0.018653 | -0.000063 | 0.012643 | 0.032487 | 0.025510 | -0.024506 | 0.023375 | 34.990 | Yes |
| rs945748 | 1 | 103483514 | T/C | -0.043491 | 0.008968 | 0.032649 | 0.017922 | 0.007728 | 0.016822 | 0.010358 | 0.011008 | -0.006699 | 0.022407 | 0.000223 | 0.020969 | 23.518 | No |
| rs61806196 | 1 | 119439951 | T/C | -0.108824 | 0.023418 | 0.122363 | 0.044189 | 0.012165 | 0.042512 | -0.032329 | 0.028573 | 0.033531 | 0.055009 | -0.010474 | 0.052682 | 21.595 | No |
| rs60077625 | 1 | 172098794 | A/G | 0.042251 | 0.009131 | 0.001804 | 0.017959 | -0.006785 | 0.016514 | -0.021421 | 0.011362 | 0.014180 | 0.022671 | 0.023062 | 0.020628 | 21.411 | No |
| rs12048049 | 1 | 218597297 | G/C | 0.048280 | 0.009447 | 0.001287 | 0.018748 | -0.017350 | 0.017264 | 0.003762 | 0.011695 | 0.031472 | 0.023584 | -0.031729 | 0.021626 | 26.118 | No |
| rs6720580 | 2 | 25270433 | C/T | 0.048594 | 0.008610 | -0.012745 | 0.017340 | -0.013117 | 0.015801 | 0.004315 | 0.010721 | -0.013566 | 0.021777 | 0.001320 | 0.019725 | 31.854 | Yes |
| rs3791679 | 2 | 56096892 | G/A | -0.072348 | 0.009832 | 0.016294 | 0.019742 | -0.021444 | 0.018310 | -0.008768 | 0.012043 | -0.002288 | 0.024726 | 0.033340 | 0.022888 | 54.146 | Yes |
| rs114707893 | 2 | 97566051 | T/C | -0.136710 | 0.026858 | 0.077278 | 0.052821 | 0.043739 | 0.049385 | -0.021101 | 0.032726 | 0.010960 | 0.065539 | 0.021415 | 0.061091 | 25.909 | No |
| rs921968 | 2 | 219272294 | T/G | 0.041795 | 0.008377 | -0.035530 | 0.016719 | 0.006683 | 0.015546 | 0.003472 | 0.010248 | -0.000633 | 0.020885 | 0.005069 | 0.019376 | 24.893 | No |
| rs55733211 | 2 | 220177603 | A/G | -0.156139 | 0.029340 | 0.085349 | 0.058089 | 0.045943 | 0.054644 | -0.012802 | 0.036081 | 0.042465 | 0.073041 | -0.023934 | 0.068485 | 28.321 | No |
| rs34855814 | 2 | 239795107 | T/C | -0.039908 | 0.008320 | 0.040431 | 0.016253 | 0.024668 | 0.015312 | 0.016104 | 0.010212 | 0.013773 | 0.020382 | -0.035931 | 0.019087 | 23.008 | No |
| rs2012641 | 3 | 37945154 | T/C | 0.054520 | 0.011421 | -0.023254 | 0.022455 | -0.060421 | 0.020938 | -0.009088 | 0.014055 | 0.017395 | 0.028158 | -0.002325 | 0.026090 | 22.788 | No |
| rs2564923 | 3 | 53103262 | G/A | -0.042782 | 0.008706 | 0.009493 | 0.017220 | 0.007710 | 0.015770 | 0.007997 | 0.010784 | -0.020515 | 0.021673 | 0.003236 | 0.019745 | 24.148 | No |
| rs6764764 | 3 | 134331167 | T/C | -0.041979 | 0.008785 | 0.006804 | 0.017523 | 0.036372 | 0.016148 | 0.001854 | 0.010888 | -0.011629 | 0.021986 | 0.010188 | 0.020145 | 22.834 | No |
| rs1344672 | 3 | 141125705 | G/C | 0.059563 | 0.008262 | 0.014313 | 0.016500 | 0.033567 | 0.015636 | 0.002094 | 0.010087 | 0.012659 | 0.020617 | -0.019050 | 0.019453 | 51.974 | Yes |
| rs764129 | 3 | 185547917 | T/C | 0.045099 | 0.008705 | -0.031237 | 0.017467 | -0.001044 | 0.015884 | -0.005644 | 0.010830 | -0.004341 | 0.021982 | 0.003434 | 0.019869 | 26.841 | No |
| rs13103931 | 4 | 17892400 | G/T | -0.073771 | 0.012267 | -0.018240 | 0.024278 | -0.002452 | 0.022291 | 0.004466 | 0.015135 | -0.007377 | 0.030496 | 0.030599 | 0.027932 | 36.166 | Yes |
| rs17720753 | 4 | 145578667 | C/T | 0.053938 | 0.008346 | -0.001731 | 0.016435 | 0.000215 | 0.015435 | 0.001458 | 0.010191 | 0.014156 | 0.020634 | -0.027584 | 0.019285 | 41.767 | Yes |
| rs35568075 | 4 | 172998242 | G/A | -0.040303 | 0.008647 | 0.017321 | 0.017268 | 0.055976 | 0.015902 | -0.009323 | 0.010753 | 0.012961 | 0.021764 | -0.003246 | 0.019951 | 21.724 | No |
| rs3846512 | 5 | 55022038 | C/T | -0.045433 | 0.008757 | 0.016547 | 0.017284 | 0.009777 | 0.015852 | -0.002999 | 0.010859 | 0.007788 | 0.021779 | -0.007408 | 0.019884 | 26.917 | No |
| rs4916664 | 5 | 88306561 | T/C | -0.043319 | 0.008566 | 0.013542 | 0.016923 | 0.014648 | 0.015502 | 0.008832 | 0.010612 | -0.000437 | 0.021363 | -0.022362 | 0.019451 | 25.574 | No |
| rs74528835 | 5 | 122028219 | G/A | -0.097937 | 0.021368 | 0.043307 | 0.042596 | 0.118188 | 0.041032 | -0.001479 | 0.026025 | 0.012241 | 0.053507 | -0.017662 | 0.050796 | 21.007 | No |
| rs56083751 | 5 | 131664638 | A/T | 0.039877 | 0.008583 | -0.001561 | 0.016903 | -0.003583 | 0.015535 | 0.014878 | 0.010653 | -0.026725 | 0.021296 | 0.000195 | 0.019431 | 21.586 | No |
| rs888678 | 5 | 134409321 | A/G | -0.039791 | 0.008438 | 0.025467 | 0.016690 | 0.008320 | 0.015667 | 0.003884 | 0.010298 | -0.007492 | 0.020823 | 0.013310 | 0.019480 | 22.238 | No |
| rs12198986 | 6 | 7720059 | A/G | 0.050642 | 0.008236 | -0.015788 | 0.016384 | 0.010015 | 0.015301 | -0.002965 | 0.010061 | -0.017548 | 0.020464 | 0.031284 | 0.019099 | 37.808 | Yes |

**Table S455:** Height $\rightarrow$ Non-HDL cholesterol (74 SNPs, 30 at the stricter selection threshold) (continued)

| | | | | Exposure | | | | | | Outcome | | | | | | | |
|---|---|---|---|---|---|---|---|---|---|---|---|---|---|---|---|---|---|
| SNP | Chr | Position (bp) | EA/OA | $\hat{\gamma}_o$ | SE | $\hat{\gamma}_f$ | SE | $\hat{\gamma}_m$ | SE | $\hat{\beta}_o$ | SE | $\hat{\beta}_f$ | SE | $\hat{\beta}_m$ | SE | $F$ | Strict |
| rs41271299 | 6 | 19839415 | T/C | 0.118654 | 0.018661 | 0.001657 | 0.036630 | 0.023292 | 0.034846 | 0.016334 | 0.022719 | -0.080801 | 0.045397 | 0.054030 | 0.043197 | 40.429 | Yes |
| rs7766641 | 6 | 26184102 | A/G | -0.060900 | 0.009435 | -0.030328 | 0.018715 | 0.025731 | 0.017390 | 0.023897 | 0.011541 | 0.006765 | 0.023355 | -0.029000 | 0.021686 | 41.663 | Yes |
| rs2736171 | 6 | 31595487 | G/A | -0.044327 | 0.008623 | 0.034145 | 0.017312 | -0.026108 | 0.016122 | 0.012774 | 0.010583 | 0.024834 | 0.021755 | -0.008231 | 0.020168 | 26.425 | No |
| rs34942621 | 6 | 33646861 | T/C | -0.064512 | 0.012255 | 0.038371 | 0.024579 | 0.055010 | 0.022921 | -0.004848 | 0.014996 | 0.047965 | 0.030791 | -0.034778 | 0.028550 | 27.711 | No |
| rs2797964 | 6 | 34185755 | T/C | -0.092294 | 0.014724 | 0.031515 | 0.029688 | -0.030223 | 0.027123 | -0.021509 | 0.018051 | 0.005674 | 0.036946 | 0.023779 | 0.033792 | 39.291 | Yes |
| rs9401883 | 6 | 126797111 | G/A | 0.040676 | 0.008526 | -0.012483 | 0.017064 | 0.030332 | 0.015634 | -0.018458 | 0.010589 | 0.012870 | 0.021511 | -0.008678 | 0.019599 | 22.761 | No |
| rs6570507 | 6 | 142679572 | A/G | -0.051327 | 0.009060 | -0.051904 | 0.017839 | 0.035117 | 0.016768 | 0.015609 | 0.011101 | -0.000215 | 0.022415 | -0.017020 | 0.020998 | 32.095 | Yes |
| rs798497 | 7 | 2795957 | G/A | -0.050050 | 0.008864 | -0.022422 | 0.017634 | -0.003661 | 0.016585 | 0.014903 | 0.010883 | 0.011117 | 0.022097 | -0.027374 | 0.020674 | 31.882 | Yes |
| rs520161 | 7 | 28210660 | C/T | -0.051040 | 0.009084 | 0.008804 | 0.018014 | -0.009387 | 0.016961 | 0.008561 | 0.011080 | 0.000696 | 0.022643 | -0.000324 | 0.021205 | 31.569 | Yes |
| rs42041 | 7 | 92246744 | G/C | 0.068559 | 0.009616 | -0.010878 | 0.018930 | 0.004470 | 0.017741 | -0.009913 | 0.011743 | 0.006030 | 0.023637 | 0.001767 | 0.022102 | 50.832 | Yes |
| rs12056672 | 8 | 57177012 | A/G | 0.055769 | 0.010036 | -0.027666 | 0.019981 | 0.011443 | 0.018384 | -0.006782 | 0.012423 | -0.013754 | 0.025141 | 0.017306 | 0.023042 | 30.879 | Yes |
| rs17212354 | 8 | 74097990 | C/T | -0.056936 | 0.012416 | 0.048250 | 0.024248 | 0.056857 | 0.022805 | -0.005524 | 0.015259 | -0.015461 | 0.030377 | 0.036127 | 0.028432 | 21.029 | No |
| rs6470764 | 8 | 130725665 | T/C | -0.053513 | 0.010193 | 0.007093 | 0.020210 | 0.000017 | 0.018917 | 0.025443 | 0.012430 | -0.015242 | 0.025362 | -0.024802 | 0.023649 | 27.562 | No |
| rs733254 | 8 | 135638632 | A/C | -0.046067 | 0.009118 | 0.014804 | 0.018248 | 0.024046 | 0.017110 | -0.002759 | 0.011167 | -0.001939 | 0.022773 | 0.003722 | 0.021291 | 25.526 | No |
| rs11144688 | 9 | 78542286 | A/G | -0.064769 | 0.012761 | 0.015153 | 0.024969 | 0.008357 | 0.023520 | 0.014019 | 0.015531 | -0.037328 | 0.031153 | 0.037795 | 0.029245 | 25.761 | No |
| rs2274692 | 9 | 98224360 | G/C | 0.050500 | 0.008903 | 0.012802 | 0.017848 | -0.029045 | 0.016300 | -0.013077 | 0.011066 | 0.024189 | 0.022450 | -0.002832 | 0.020391 | 32.174 | Yes |
| rs7856267 | 9 | 99131139 | C/T | 0.059198 | 0.010707 | -0.025504 | 0.020968 | 0.000653 | 0.019514 | -0.024984 | 0.013204 | 0.024600 | 0.026380 | 0.003514 | 0.024368 | 30.569 | Yes |
| rs12156470 | 9 | 119150166 | G/T | 0.048958 | 0.010494 | -0.072819 | 0.020528 | -0.007287 | 0.019177 | 0.002177 | 0.013003 | 0.015599 | 0.025928 | -0.022788 | 0.024005 | 21.765 | No |
| rs7466269 | 9 | 133464084 | G/A | -0.043940 | 0.008575 | -0.008515 | 0.017133 | 0.030863 | 0.016120 | -0.000350 | 0.010495 | 0.008079 | 0.021457 | -0.017940 | 0.020093 | 26.257 | No |
| rs7092536 | 10 | 81131332 | C/A | -0.043210 | 0.008685 | 0.026210 | 0.017191 | -0.004988 | 0.015697 | -0.013021 | 0.010748 | 0.001655 | 0.021632 | 0.022842 | 0.019678 | 24.753 | No |
| rs10883103 | 10 | 100220280 | G/A | -0.043356 | 0.008957 | 0.053694 | 0.017822 | 0.017831 | 0.016555 | 0.016792 | 0.011113 | -0.027833 | 0.022417 | -0.003918 | 0.020690 | 23.430 | No |
| rs7952436 | 11 | 67024534 | T/C | -0.136669 | 0.014889 | 0.015404 | 0.029136 | 0.036298 | 0.027368 | 0.040857 | 0.018194 | -0.052800 | 0.036666 | -0.017509 | 0.034187 | 84.258 | Yes |
| rs11049681 | 12 | 28661655 | G/A | -0.054792 | 0.008822 | 0.050591 | 0.017538 | -0.024439 | 0.016504 | -0.015542 | 0.010783 | 0.003202 | 0.021984 | 0.022172 | 0.020622 | 38.574 | Yes |
| rs7959830 | 12 | 66347368 | T/G | -0.065009 | 0.008671 | 0.012622 | 0.017417 | -0.001016 | 0.016030 | 0.023846 | 0.010756 | -0.055182 | 0.021859 | 0.015471 | 0.020010 | 56.209 | Yes |
| rs10748128 | 12 | 69827658 | T/G | 0.040045 | 0.008696 | 0.004144 | 0.017185 | -0.010979 | 0.016188 | -0.016237 | 0.010634 | 0.023429 | 0.021505 | 0.003538 | 0.020171 | 21.206 | No |

**Table S455:** Height $\rightarrow$ Non-HDL cholesterol (74 SNPs, 30 at the stricter selection threshold) (continued)

| | | | | Exposure | | | | | | Outcome | | | | | | | |
|---|---|---|---|---|---|---|---|---|---|---|---|---|---|---|---|---|---|
| SNP | Chr | Position (bp) | EA/OA | $\hat{\gamma}_o$ | SE | $\hat{\gamma}_f$ | SE | $\hat{\gamma}_m$ | SE | $\hat{\beta}_o$ | SE | $\hat{\beta}_f$ | SE | $\hat{\beta}_m$ | SE | $F$ | Strict |
| rs2072593 | 12 | 93970026 | C/T | 0.056006 | 0.010114 | 0.004051 | 0.020202 | -0.018777 | 0.018881 | -0.015812 | 0.012370 | 0.031041 | 0.025228 | -0.006770 | 0.023485 | 30.664 | Yes |
| rs12829636 | 12 | 94639322 | G/A | 0.085904 | 0.018137 | -0.078389 | 0.035423 | -0.083420 | 0.033679 | -0.004143 | 0.022337 | 0.078570 | 0.044307 | -0.078153 | 0.041916 | 22.433 | No |
| rs10778161 | 12 | 102367384 | G/A | 0.045063 | 0.009394 | -0.016912 | 0.018761 | -0.019555 | 0.017279 | 0.007568 | 0.011656 | -0.065728 | 0.023729 | 0.052536 | 0.021753 | 23.011 | No |
| rs4942901 | 13 | 50548415 | T/C | 0.055032 | 0.009617 | -0.027043 | 0.019577 | 0.003686 | 0.017854 | -0.014231 | 0.011894 | -0.005407 | 0.024727 | 0.029089 | 0.022508 | 32.745 | Yes |
| rs2295164 | 14 | 92450384 | T/C | -0.047776 | 0.008496 | 0.041482 | 0.016798 | -0.001718 | 0.015497 | -0.006558 | 0.010590 | 0.011729 | 0.021294 | 0.004489 | 0.019455 | 31.622 | Yes |
| rs12592845 | 15 | 48684958 | T/C | -0.067784 | 0.014536 | 0.022943 | 0.028821 | 0.039249 | 0.026937 | 0.000348 | 0.017733 | 0.031164 | 0.036179 | -0.036318 | 0.033701 | 21.745 | No |
| rs35874463 | 15 | 67457698 | G/A | 0.080600 | 0.017213 | 0.001369 | 0.035040 | 0.012272 | 0.033075 | 0.032234 | 0.020955 | 0.031073 | 0.043608 | -0.096411 | 0.041068 | 21.926 | No |
| rs5742915 | 15 | 74336633 | C/T | 0.039501 | 0.008262 | -0.007920 | 0.016312 | -0.002092 | 0.015112 | -0.018216 | 0.010125 | 0.021803 | 0.020424 | 0.003172 | 0.018874 | 22.858 | No |
| rs4842838 | 15 | 84582124 | T/G | 0.056720 | 0.008263 | 0.015479 | 0.016357 | -0.026576 | 0.015346 | 0.011211 | 0.010117 | 0.004737 | 0.020491 | -0.025024 | 0.019194 | 47.119 | Yes |
| rs1516796 | 15 | 89353798 | A/C | 0.039288 | 0.008578 | -0.001272 | 0.016858 | -0.009328 | 0.015517 | -0.004408 | 0.010650 | 0.001935 | 0.021234 | 0.005032 | 0.019429 | 20.977 | No |
| rs28407189 | 15 | 89400680 | G/A | -0.138346 | 0.023735 | 0.047370 | 0.048157 | -0.080222 | 0.045666 | 0.038309 | 0.029033 | -0.006066 | 0.060150 | -0.050999 | 0.056556 | 33.975 | Yes |
| rs12148547 | 15 | 89446301 | A/G | -0.047538 | 0.009420 | 0.054422 | 0.018609 | -0.003463 | 0.017088 | 0.005693 | 0.011643 | -0.017591 | 0.023481 | 0.013695 | 0.021485 | 25.467 | No |
| rs2871865 | 15 | 99194896 | G/C | -0.075896 | 0.012901 | 0.012448 | 0.025747 | 0.012762 | 0.023822 | 0.002506 | 0.015774 | -0.008825 | 0.031999 | 0.017993 | 0.029667 | 34.609 | Yes |
| rs72755233 | 15 | 100692953 | A/G | -0.067792 | 0.012990 | 0.013854 | 0.025788 | -0.057035 | 0.024164 | -0.035663 | 0.015874 | 0.001504 | 0.032373 | 0.081926 | 0.030329 | 27.236 | No |
| rs78008686 | 16 | 71455088 | T/C | 0.096667 | 0.019265 | -0.143425 | 0.037455 | -0.004307 | 0.035298 | -0.059089 | 0.023706 | 0.012528 | 0.047251 | 0.032249 | 0.044477 | 25.178 | No |
| rs542939 | 17 | 27889986 | C/T | 0.046985 | 0.008690 | -0.024395 | 0.017121 | -0.006971 | 0.015956 | -0.014530 | 0.010635 | 0.012798 | 0.021469 | -0.001725 | 0.019918 | 29.233 | No |
| rs7405472 | 17 | 43222942 | C/G | -0.044347 | 0.009106 | 0.002892 | 0.018116 | 0.025140 | 0.016732 | -0.001219 | 0.011305 | 0.000182 | 0.022850 | 0.008462 | 0.020964 | 23.718 | No |
| rs9905385 | 17 | 59498250 | G/A | -0.063253 | 0.009021 | 0.017280 | 0.017817 | 0.008655 | 0.016324 | -0.008094 | 0.011199 | -0.013948 | 0.022506 | 0.021492 | 0.020488 | 49.165 | Yes |
| rs2854201 | 17 | 61947754 | A/G | 0.053546 | 0.009413 | -0.002523 | 0.018641 | -0.004038 | 0.017185 | -0.008890 | 0.011656 | 0.039420 | 0.023354 | -0.036427 | 0.021363 | 32.359 | Yes |
| rs35699973 | 18 | 20726731 | A/G | 0.059643 | 0.010361 | -0.014914 | 0.020965 | 0.038472 | 0.019123 | 0.014576 | 0.012783 | -0.023215 | 0.026342 | 0.004993 | 0.023974 | 33.137 | Yes |
| rs6054427 | 20 | 6635266 | A/G | -0.047730 | 0.008766 | 0.028634 | 0.017591 | -0.028130 | 0.016171 | 0.002879 | 0.010868 | 0.009662 | 0.022174 | -0.023840 | 0.020279 | 29.647 | No |
| rs143384 | 20 | 34025756 | G/A | 0.068549 | 0.008393 | 0.024968 | 0.016895 | 0.015584 | 0.015716 | -0.012961 | 0.010258 | -0.016353 | 0.021095 | 0.015380 | 0.019615 | 66.706 | Yes |
| rs3827339 | 22 | 33113688 | C/A | -0.052710 | 0.011359 | 0.030721 | 0.022258 | 0.022464 | 0.020529 | 0.007822 | 0.014022 | -0.024792 | 0.028023 | 0.010331 | 0.025725 | 21.533 | No |
| rs112004665 | 22 | 43637078 | T/C | -0.068016 | 0.013478 | 0.052076 | 0.026973 | 0.074933 | 0.024873 | -0.028985 | 0.016612 | -0.016899 | 0.033839 | 0.062520 | 0.031182 | 25.467 | No |

**Table S456:** Height $\rightarrow$ Number of children (74 SNPs, 30 at the stricter selection threshold)

| | | | | Exposure | | | | | | Outcome | | | | | | | |
|---|---|---|---|---|---|---|---|---|---|---|---|---|---|---|---|---|---|
| SNP | Chr | Position (bp) | EA/OA | $\hat{\gamma}_o$ | SE | $\hat{\gamma}_f$ | SE | $\hat{\gamma}_m$ | SE | $\hat{\beta}_o$ | SE | $\hat{\beta}_f$ | SE | $\hat{\beta}_m$ | SE | $F$ | Strict |
| rs721651 | 1 | 41563329 | C/A | -0.060690 | 0.010260 | 0.021075 | 0.020269 | 0.009006 | 0.018653 | 0.003180 | 0.012413 | 0.015161 | 0.024910 | -0.022607 | 0.022772 | 34.990 | Yes |
| rs945748 | 1 | 103483514 | T/C | -0.043491 | 0.008968 | 0.032649 | 0.017922 | 0.007728 | 0.016822 | 0.000961 | 0.010790 | -0.023336 | 0.021906 | 0.020845 | 0.020449 | 23.518 | No |
| rs61806196 | 1 | 119439951 | T/C | -0.108824 | 0.023418 | 0.122363 | 0.044189 | 0.012165 | 0.042512 | -0.002312 | 0.028095 | -0.043442 | 0.053919 | 0.057019 | 0.051655 | 21.595 | No |
| rs60077625 | 1 | 172098794 | A/G | 0.042251 | 0.009131 | 0.001804 | 0.017959 | -0.006785 | 0.016514 | 0.019307 | 0.011165 | -0.041994 | 0.022168 | -0.000948 | 0.020146 | 21.411 | No |
| rs12048049 | 1 | 218597297 | G/C | 0.048280 | 0.009447 | 0.001287 | 0.018748 | -0.017350 | 0.017264 | -0.003181 | 0.011494 | -0.004504 | 0.023069 | 0.004676 | 0.021109 | 26.118 | No |
| rs6720580 | 2 | 25270433 | C/T | 0.048594 | 0.008610 | -0.012745 | 0.017340 | -0.013117 | 0.015801 | -0.009951 | 0.010554 | 0.036377 | 0.021263 | -0.015581 | 0.019231 | 31.854 | Yes |
| rs3791679 | 2 | 56096892 | G/A | -0.072348 | 0.009832 | 0.016294 | 0.019742 | -0.021444 | 0.018310 | 0.002932 | 0.011778 | 0.001969 | 0.024086 | -0.009244 | 0.022252 | 54.146 | Yes |
| rs114707893 | 2 | 97566051 | T/C | -0.136710 | 0.026858 | 0.077278 | 0.052821 | 0.043739 | 0.049385 | 0.011053 | 0.031996 | -0.065743 | 0.064014 | 0.040704 | 0.059439 | 25.909 | No |
| rs921968 | 2 | 219272294 | T/G | 0.041795 | 0.008377 | -0.035530 | 0.016719 | 0.006683 | 0.015546 | -0.010291 | 0.010030 | 0.015353 | 0.020377 | 0.003541 | 0.018867 | 24.893 | No |
| rs55733211 | 2 | 220177603 | A/G | -0.156139 | 0.029340 | 0.085349 | 0.058089 | 0.045943 | 0.054644 | -0.017233 | 0.035276 | 0.046914 | 0.071315 | -0.005621 | 0.066578 | 28.321 | No |
| rs34855814 | 2 | 239795107 | T/C | -0.039908 | 0.008320 | 0.040431 | 0.016253 | 0.024668 | 0.015312 | 0.020232 | 0.009992 | -0.030036 | 0.019889 | -0.005943 | 0.018626 | 23.008 | No |
| rs2012641 | 3 | 37945154 | T/C | 0.054520 | 0.011421 | -0.023254 | 0.022455 | -0.060421 | 0.020938 | -0.009911 | 0.013799 | -0.004288 | 0.027577 | 0.025445 | 0.025491 | 22.788 | No |
| rs2564923 | 3 | 53103262 | G/A | -0.042782 | 0.008706 | 0.009493 | 0.017220 | 0.007710 | 0.015770 | -0.005228 | 0.010609 | 0.021759 | 0.021214 | -0.005747 | 0.019265 | 24.148 | No |
| rs6764764 | 3 | 134331167 | T/C | -0.041979 | 0.008785 | 0.006804 | 0.017523 | 0.036372 | 0.016148 | -0.005688 | 0.010726 | 0.038617 | 0.021589 | -0.022870 | 0.019696 | 22.834 | No |
| rs1344672 | 3 | 141125705 | G/C | 0.059563 | 0.008262 | 0.014313 | 0.016500 | 0.033567 | 0.015636 | -0.004658 | 0.009889 | 0.001617 | 0.020142 | 0.006287 | 0.018954 | 51.974 | Yes |
| rs764129 | 3 | 185547917 | T/C | 0.045099 | 0.008705 | -0.031237 | 0.017467 | -0.001044 | 0.015884 | -0.017052 | 0.010678 | 0.032163 | 0.021490 | 0.003726 | 0.019393 | 26.841 | No |
| rs13103931 | 4 | 17892400 | G/T | -0.073771 | 0.012267 | -0.018240 | 0.024278 | -0.002452 | 0.022291 | 0.001118 | 0.014842 | -0.002948 | 0.029677 | 0.000587 | 0.027171 | 36.166 | Yes |
| rs17720753 | 4 | 145578667 | C/T | 0.053938 | 0.008346 | -0.001731 | 0.016435 | 0.000215 | 0.015435 | 0.004564 | 0.009975 | -0.014150 | 0.020122 | 0.002517 | 0.018792 | 41.767 | Yes |
| rs35568075 | 4 | 172998242 | G/A | -0.040303 | 0.008647 | 0.017321 | 0.017268 | 0.055976 | 0.015902 | 0.006199 | 0.010576 | -0.031557 | 0.021289 | 0.022739 | 0.019449 | 21.724 | No |
| rs3846512 | 5 | 55022038 | C/T | -0.045433 | 0.008757 | 0.016547 | 0.017284 | 0.009777 | 0.015852 | 0.010576 | 0.010703 | -0.020946 | 0.021297 | 0.001752 | 0.019374 | 26.917 | No |
| rs4916664 | 5 | 88306561 | T/C | -0.043319 | 0.008566 | 0.013542 | 0.016923 | 0.014648 | 0.015502 | 0.001471 | 0.010462 | -0.011120 | 0.020855 | 0.001731 | 0.018930 | 25.574 | No |
| rs74528835 | 5 | 122028219 | G/A | -0.097937 | 0.021368 | 0.043307 | 0.042596 | 0.118188 | 0.041032 | 0.038341 | 0.025596 | -0.043595 | 0.052434 | -0.021075 | 0.049968 | 21.007 | No |
| rs56083751 | 5 | 131664638 | A/T | 0.039877 | 0.008583 | -0.001561 | 0.016903 | -0.003583 | 0.015535 | 0.020963 | 0.010488 | -0.038367 | 0.020832 | 0.009544 | 0.018923 | 21.586 | No |
| rs888678 | 5 | 134409321 | A/G | -0.039791 | 0.008438 | 0.025467 | 0.016690 | 0.008320 | 0.015667 | -0.006739 | 0.010083 | 0.006075 | 0.020390 | 0.003373 | 0.019042 | 22.238 | No |
| rs12198986 | 6 | 7720059 | A/G | 0.050642 | 0.008236 | -0.015788 | 0.016384 | 0.010015 | 0.015301 | -0.022143 | 0.009858 | 0.014127 | 0.019995 | 0.023840 | 0.018596 | 37.808 | Yes |

**Table S456:** Height $\rightarrow$ Number of children (74 SNPs, 30 at the stricter selection threshold) (continued)

| | | | | Exposure | | | | | | Outcome | | | | | | | |
|---|---|---|---|---|---|---|---|---|---|---|---|---|---|---|---|---|---|
| SNP | Chr | Position (bp) | EA/OA | $\hat{\gamma}_o$ | SE | $\hat{\gamma}_f$ | SE | $\hat{\gamma}_m$ | SE | $\hat{\beta}_o$ | SE | $\hat{\beta}_f$ | SE | $\hat{\beta}_m$ | SE | $F$ | Strict |
| rs41271299 | 6 | 19839415 | T/C | 0.118654 | 0.018661 | 0.001657 | 0.036630 | 0.023292 | 0.034846 | 0.000447 | 0.022321 | -0.012989 | 0.044781 | 0.021791 | 0.042227 | 40.429 | Yes |
| rs7766641 | 6 | 26184102 | A/G | -0.060900 | 0.009435 | -0.030328 | 0.018715 | 0.025731 | 0.017390 | -0.002987 | 0.011297 | -0.000961 | 0.022815 | 0.018727 | 0.021178 | 41.663 | Yes |
| rs2736171 | 6 | 31595487 | G/A | -0.044327 | 0.008623 | 0.034145 | 0.017312 | -0.026108 | 0.016122 | 0.003070 | 0.010386 | 0.008161 | 0.021245 | -0.009705 | 0.019673 | 26.425 | No |
| rs34942621 | 6 | 33646861 | T/C | -0.064512 | 0.012255 | 0.038371 | 0.024579 | 0.055010 | 0.022921 | 0.000016 | 0.014647 | -0.002180 | 0.030050 | 0.002619 | 0.027879 | 27.711 | No |
| rs2797964 | 6 | 34185755 | T/C | -0.092294 | 0.014724 | 0.031515 | 0.029688 | -0.030223 | 0.027123 | 0.009116 | 0.017713 | 0.006242 | 0.036107 | -0.018130 | 0.032847 | 39.291 | Yes |
| rs9401883 | 6 | 126797111 | G/A | 0.040676 | 0.008526 | -0.012483 | 0.017064 | 0.030332 | 0.015634 | 0.019346 | 0.010432 | -0.038293 | 0.021085 | 0.004670 | 0.019182 | 22.761 | No |
| rs6570507 | 6 | 142679572 | A/G | -0.051327 | 0.009060 | -0.051904 | 0.017839 | 0.035117 | 0.016768 | 0.010046 | 0.010850 | -0.001923 | 0.021828 | -0.010434 | 0.020402 | 32.095 | Yes |
| rs798497 | 7 | 2795957 | G/A | -0.050050 | 0.008864 | -0.022422 | 0.017634 | -0.003661 | 0.016585 | 0.000600 | 0.010655 | -0.005118 | 0.021537 | -0.001426 | 0.020148 | 31.882 | Yes |
| rs520161 | 7 | 28210660 | C/T | -0.051040 | 0.009084 | 0.008804 | 0.018014 | -0.009387 | 0.016961 | 0.006740 | 0.010851 | 0.011742 | 0.022025 | -0.028469 | 0.020592 | 31.569 | Yes |
| rs42041 | 7 | 92246744 | G/C | 0.068559 | 0.009616 | -0.010878 | 0.018930 | 0.004470 | 0.017741 | -0.021605 | 0.011495 | 0.056978 | 0.023065 | -0.018843 | 0.021501 | 50.832 | Yes |
| rs12056672 | 8 | 57177012 | A/G | 0.055769 | 0.010036 | -0.027666 | 0.019981 | 0.011443 | 0.018384 | 0.018909 | 0.012195 | -0.016831 | 0.024565 | -0.015567 | 0.022454 | 30.879 | Yes |
| rs17212354 | 8 | 74097990 | C/T | -0.056936 | 0.012416 | 0.048250 | 0.024248 | 0.056857 | 0.022805 | 0.002918 | 0.014980 | 0.001417 | 0.029740 | -0.025062 | 0.027810 | 21.029 | No |
| rs6470764 | 8 | 130725665 | T/C | -0.053513 | 0.010193 | 0.007093 | 0.020210 | 0.000017 | 0.018917 | 0.000365 | 0.012206 | 0.012125 | 0.024660 | -0.009515 | 0.022993 | 27.562 | No |
| rs733254 | 8 | 135638632 | A/C | -0.046067 | 0.009118 | 0.014804 | 0.018248 | 0.024046 | 0.017110 | 0.000030 | 0.010919 | 0.001804 | 0.022218 | -0.010370 | 0.020760 | 25.526 | No |
| rs11144688 | 9 | 78542286 | A/G | -0.064769 | 0.012761 | 0.015153 | 0.024969 | 0.008357 | 0.023520 | -0.025121 | 0.015218 | 0.042544 | 0.030417 | 0.007869 | 0.028523 | 25.761 | No |
| rs2274692 | 9 | 98224360 | G/C | 0.050500 | 0.008903 | 0.012802 | 0.017848 | -0.029045 | 0.016300 | -0.005119 | 0.010869 | 0.008409 | 0.021946 | -0.009819 | 0.019911 | 32.174 | Yes |
| rs7856267 | 9 | 99131139 | C/T | 0.059198 | 0.010707 | -0.025504 | 0.020968 | 0.000653 | 0.019514 | -0.004233 | 0.012968 | -0.001197 | 0.025786 | 0.005447 | 0.023787 | 30.569 | Yes |
| rs12156470 | 9 | 119150166 | G/T | 0.048958 | 0.010494 | -0.072819 | 0.020528 | -0.007287 | 0.019177 | -0.015015 | 0.012777 | -0.017268 | 0.025309 | 0.049608 | 0.023394 | 21.765 | No |
| rs7466269 | 9 | 133464084 | G/A | -0.043940 | 0.008575 | -0.008515 | 0.017133 | 0.030863 | 0.016120 | 0.006613 | 0.010272 | 0.001701 | 0.020909 | -0.017904 | 0.019547 | 26.257 | No |
| rs7092536 | 10 | 81131332 | C/A | -0.043210 | 0.008685 | 0.026210 | 0.017191 | -0.004988 | 0.015697 | 0.001222 | 0.010567 | 0.010099 | 0.021105 | -0.005620 | 0.019133 | 24.753 | No |
| rs10883103 | 10 | 100220280 | G/A | -0.043356 | 0.008957 | 0.053694 | 0.017822 | 0.017831 | 0.016555 | 0.009468 | 0.010920 | 0.005374 | 0.021950 | -0.018066 | 0.020176 | 23.430 | No |
| rs7952436 | 11 | 67024534 | T/C | -0.136669 | 0.014889 | 0.015404 | 0.029136 | 0.036298 | 0.027368 | 0.006904 | 0.017864 | 0.001646 | 0.035678 | -0.014120 | 0.033322 | 84.258 | Yes |
| rs11049681 | 12 | 28661655 | G/A | -0.054792 | 0.008822 | 0.050591 | 0.017538 | -0.024439 | 0.016504 | 0.014553 | 0.010558 | -0.026323 | 0.021416 | 0.008760 | 0.020048 | 38.574 | Yes |
| rs7959830 | 12 | 66347368 | T/G | -0.065009 | 0.008671 | 0.012622 | 0.017417 | -0.001016 | 0.016030 | -0.008234 | 0.010586 | 0.009564 | 0.021387 | 0.012827 | 0.019510 | 56.209 | Yes |
| rs10748128 | 12 | 69827658 | T/G | 0.040045 | 0.008696 | 0.004144 | 0.017185 | -0.010979 | 0.016188 | -0.011395 | 0.010410 | 0.024075 | 0.021043 | -0.004929 | 0.019717 | 21.206 | No |

**Table S456:** Height $\rightarrow$ Number of children (74 SNPs, 30 at the stricter selection threshold) (continued)

| | | | | Exposure | | | | | | Outcome | | | | | | | |
|---|---|---|---|---|---|---|---|---|---|---|---|---|---|---|---|---|---|
| SNP | Chr | Position (bp) | EA/OA | $\hat{\gamma}_o$ | SE | $\hat{\gamma}_f$ | SE | $\hat{\gamma}_m$ | SE | $\hat{\beta}_o$ | SE | $\hat{\beta}_f$ | SE | $\hat{\beta}_m$ | SE | $F$ | Strict |
| rs2072593 | 12 | 93970026 | C/T | 0.056006 | 0.010114 | 0.004051 | 0.020202 | -0.018777 | 0.018881 | -0.003222 | 0.012119 | 0.019536 | 0.024614 | -0.017968 | 0.022914 | 30.664 | Yes |
| rs12829636 | 12 | 94639322 | G/A | 0.085904 | 0.018137 | -0.078389 | 0.035423 | -0.083420 | 0.033679 | 0.024291 | 0.021813 | -0.081077 | 0.043332 | 0.025980 | 0.040859 | 22.433 | No |
| rs10778161 | 12 | 102367384 | G/A | 0.045063 | 0.009394 | -0.016912 | 0.018761 | -0.019555 | 0.017279 | 0.014796 | 0.011475 | -0.009783 | 0.023156 | -0.014437 | 0.021128 | 23.011 | No |
| rs4942901 | 13 | 50548415 | T/C | 0.055032 | 0.009617 | -0.027043 | 0.019577 | 0.003686 | 0.017854 | 0.001095 | 0.011719 | 0.018569 | 0.024103 | -0.020747 | 0.021857 | 32.745 | Yes |
| rs2295164 | 14 | 92450384 | T/C | -0.047776 | 0.008496 | 0.041482 | 0.016798 | -0.001718 | 0.015497 | 0.007393 | 0.010419 | -0.003002 | 0.020769 | -0.008040 | 0.018936 | 31.622 | Yes |
| rs12592845 | 15 | 48684958 | T/C | -0.067784 | 0.014536 | 0.022943 | 0.028821 | 0.039249 | 0.026937 | -0.000124 | 0.017393 | -0.034329 | 0.035134 | 0.027361 | 0.032662 | 21.745 | No |
| rs35874463 | 15 | 67457698 | G/A | 0.080600 | 0.017213 | 0.001369 | 0.035040 | 0.012272 | 0.033075 | -0.033488 | 0.020607 | 0.013279 | 0.042497 | 0.050034 | 0.039957 | 21.926 | No |
| rs5742915 | 15 | 74336633 | C/T | 0.039501 | 0.008262 | -0.007920 | 0.016312 | -0.002092 | 0.015112 | -0.008389 | 0.009929 | 0.017396 | 0.019923 | -0.009997 | 0.018397 | 22.858 | No |
| rs4842838 | 15 | 84582124 | T/G | 0.056720 | 0.008263 | 0.015479 | 0.016357 | -0.026576 | 0.015346 | 0.003758 | 0.009903 | 0.006480 | 0.019995 | -0.019054 | 0.018679 | 47.119 | Yes |
| rs1516796 | 15 | 89353798 | A/C | 0.039288 | 0.008578 | -0.001272 | 0.016858 | -0.009328 | 0.015517 | 0.000031 | 0.010473 | -0.016618 | 0.020776 | 0.011011 | 0.018961 | 20.977 | No |
| rs28407189 | 15 | 89400680 | G/A | -0.138346 | 0.023735 | 0.047370 | 0.048157 | -0.080222 | 0.045666 | -0.050259 | 0.028416 | 0.083183 | 0.058900 | 0.004319 | 0.055471 | 33.975 | Yes |
| rs12148547 | 15 | 89446301 | A/G | -0.047538 | 0.009420 | 0.054422 | 0.018609 | -0.003463 | 0.017088 | -0.008881 | 0.011447 | 0.013013 | 0.022903 | 0.002871 | 0.020879 | 25.467 | No |
| rs2871865 | 15 | 99194896 | G/C | -0.075896 | 0.012901 | 0.012448 | 0.025747 | 0.012762 | 0.023822 | -0.011394 | 0.015467 | 0.001024 | 0.031258 | 0.021321 | 0.028850 | 34.609 | Yes |
| rs72755233 | 15 | 100692953 | A/G | -0.067792 | 0.012990 | 0.013854 | 0.025788 | -0.057035 | 0.024164 | 0.007559 | 0.015546 | -0.024619 | 0.031505 | 0.017082 | 0.029430 | 27.236 | No |
| rs78008686 | 16 | 71455088 | T/C | 0.096667 | 0.019265 | -0.143425 | 0.037455 | -0.004307 | 0.035298 | -0.011177 | 0.023120 | -0.012559 | 0.045730 | 0.042605 | 0.042843 | 25.178 | No |
| rs542939 | 17 | 27889986 | C/T | 0.046985 | 0.008690 | -0.024395 | 0.017121 | -0.006971 | 0.015956 | -0.002815 | 0.010411 | -0.028524 | 0.020973 | 0.037395 | 0.019418 | 29.233 | No |
| rs7405472 | 17 | 43222942 | C/G | -0.044347 | 0.009106 | 0.002892 | 0.018116 | 0.025140 | 0.016732 | 0.003032 | 0.011111 | -0.016067 | 0.022271 | -0.006905 | 0.020389 | 23.718 | No |
| rs9905385 | 17 | 59498250 | G/A | -0.063253 | 0.009021 | 0.017280 | 0.017817 | 0.008655 | 0.016324 | 0.026505 | 0.011006 | -0.026996 | 0.021935 | -0.025693 | 0.019941 | 49.165 | Yes |
| rs2854201 | 17 | 61947754 | A/G | 0.053546 | 0.009413 | -0.002523 | 0.018641 | -0.004038 | 0.017185 | -0.005661 | 0.011439 | -0.001046 | 0.022847 | 0.012437 | 0.020880 | 32.359 | Yes |
| rs35699973 | 18 | 20726731 | A/G | 0.059643 | 0.010361 | -0.014914 | 0.020965 | 0.038472 | 0.019123 | 0.000576 | 0.012524 | 0.011085 | 0.025609 | -0.018654 | 0.023267 | 33.137 | Yes |
| rs6054427 | 20 | 6635266 | A/G | -0.047730 | 0.008766 | 0.028634 | 0.017591 | -0.028130 | 0.016171 | -0.003273 | 0.010726 | 0.003437 | 0.021666 | -0.003362 | 0.019733 | 29.647 | No |
| rs143384 | 20 | 34025756 | G/A | 0.068549 | 0.008393 | 0.024968 | 0.016895 | 0.015584 | 0.015716 | 0.007127 | 0.010049 | -0.018137 | 0.020610 | 0.005502 | 0.019125 | 66.706 | Yes |
| rs3827339 | 22 | 33113688 | C/A | -0.052710 | 0.011359 | 0.030721 | 0.022258 | 0.022464 | 0.020529 | -0.008285 | 0.013775 | -0.005421 | 0.027365 | 0.017826 | 0.025075 | 21.533 | No |
| rs112004665 | 22 | 43637078 | T/C | -0.068016 | 0.013478 | 0.052076 | 0.026973 | 0.074933 | 0.024873 | 0.017968 | 0.016308 | -0.024341 | 0.032956 | -0.009464 | 0.030315 | 25.467 | No |

**Table S457:** Height $\rightarrow$ Self-rated health (74 SNPs, 30 at the stricter selection threshold)

| | | | | Exposure | | | | | | Outcome | | | | | | | |
|---|---|---|---|---|---|---|---|---|---|---|---|---|---|---|---|---|---|
| SNP | Chr | Position (bp) | EA/OA | $\hat{\gamma}_o$ | SE | $\hat{\gamma}_f$ | SE | $\hat{\gamma}_m$ | SE | $\hat{\beta}_o$ | SE | $\hat{\beta}_f$ | SE | $\hat{\beta}_m$ | SE | $F$ | Strict |
| rs721651 | 1 | 41563329 | C/A | -0.060690 | 0.010260 | 0.021075 | 0.020269 | 0.009006 | 0.018653 | 0.004214 | 0.012462 | -0.012253 | 0.024977 | 0.020525 | 0.022849 | 34.990 | Yes |
| rs945748 | 1 | 103483514 | T/C | -0.043491 | 0.008968 | 0.032649 | 0.017922 | 0.007728 | 0.016822 | -0.003707 | 0.010834 | 0.004649 | 0.021973 | -0.008189 | 0.020521 | 23.518 | No |
| rs61806196 | 1 | 119439951 | T/C | -0.108824 | 0.023418 | 0.122363 | 0.044189 | 0.012165 | 0.042512 | 0.009398 | 0.028223 | -0.076638 | 0.054068 | 0.069423 | 0.051800 | 21.595 | No |
| rs60077625 | 1 | 172098794 | A/G | 0.042251 | 0.009131 | 0.001804 | 0.017959 | -0.006785 | 0.016514 | -0.005476 | 0.011200 | -0.003225 | 0.022217 | 0.006146 | 0.020211 | 21.411 | No |
| rs12048049 | 1 | 218597297 | G/C | 0.048280 | 0.009447 | 0.001287 | 0.018748 | -0.017350 | 0.017264 | -0.014437 | 0.011539 | 0.013100 | 0.023121 | 0.014226 | 0.021150 | 26.118 | No |
| rs6720580 | 2 | 25270433 | C/T | 0.048594 | 0.008610 | -0.012745 | 0.017340 | -0.013117 | 0.015801 | 0.006222 | 0.010585 | 0.005262 | 0.021318 | -0.014969 | 0.019289 | 31.854 | Yes |
| rs3791679 | 2 | 56096892 | G/A | -0.072348 | 0.009832 | 0.016294 | 0.019742 | -0.021444 | 0.018310 | 0.002640 | 0.011835 | -0.000963 | 0.024157 | 0.004611 | 0.022315 | 54.146 | Yes |
| rs114707893 | 2 | 97566051 | T/C | -0.136710 | 0.026858 | 0.077278 | 0.052821 | 0.043739 | 0.049385 | -0.026993 | 0.032209 | -0.030212 | 0.064326 | 0.068225 | 0.059710 | 25.909 | No |
| rs921968 | 2 | 219272294 | T/G | 0.041795 | 0.008377 | -0.035530 | 0.016719 | 0.006683 | 0.015546 | 0.000005 | 0.010082 | 0.016947 | 0.020433 | -0.012868 | 0.018920 | 24.893 | No |
| rs55733211 | 2 | 220177603 | A/G | -0.156139 | 0.029340 | 0.085349 | 0.058089 | 0.045943 | 0.054644 | 0.029264 | 0.035391 | 0.062290 | 0.071562 | -0.108934 | 0.066839 | 28.321 | No |
| rs34855814 | 2 | 239795107 | T/C | -0.039908 | 0.008320 | 0.040431 | 0.016253 | 0.024668 | 0.015312 | 0.007405 | 0.010036 | -0.016731 | 0.019951 | -0.008598 | 0.018691 | 23.008 | No |
| rs2012641 | 3 | 37945154 | T/C | 0.054520 | 0.011421 | -0.023254 | 0.022455 | -0.060421 | 0.020938 | -0.010435 | 0.013864 | 0.034485 | 0.027654 | -0.006783 | 0.025555 | 22.788 | No |
| rs2564923 | 3 | 53103262 | G/A | -0.042782 | 0.008706 | 0.009493 | 0.017220 | 0.007710 | 0.015770 | 0.022044 | 0.010648 | 0.003448 | 0.021269 | -0.053801 | 0.019325 | 24.148 | No |
| rs6764764 | 3 | 134331167 | T/C | -0.041979 | 0.008785 | 0.006804 | 0.017523 | 0.036372 | 0.016148 | -0.012739 | 0.010757 | -0.004060 | 0.021661 | 0.036551 | 0.019778 | 22.834 | No |
| rs1344672 | 3 | 141125705 | G/C | 0.059563 | 0.008262 | 0.014313 | 0.016500 | 0.033567 | 0.015636 | -0.002675 | 0.009936 | 0.009948 | 0.020204 | -0.005971 | 0.019021 | 51.974 | Yes |
| rs764129 | 3 | 185547917 | T/C | 0.045099 | 0.008705 | -0.031237 | 0.017467 | -0.001044 | 0.015884 | 0.008220 | 0.010713 | 0.000367 | 0.021557 | -0.024883 | 0.019462 | 26.841 | No |
| rs13103931 | 4 | 17892400 | G/T | -0.073771 | 0.012267 | -0.018240 | 0.024278 | -0.002452 | 0.022291 | -0.009243 | 0.014893 | -0.038971 | 0.029714 | 0.032508 | 0.027223 | 36.166 | Yes |
| rs17720753 | 4 | 145578667 | C/T | 0.053938 | 0.008346 | -0.001731 | 0.016435 | 0.000215 | 0.015435 | 0.007250 | 0.010025 | -0.000343 | 0.020186 | -0.007752 | 0.018859 | 41.767 | Yes |
| rs35568075 | 4 | 172998242 | G/A | -0.040303 | 0.008647 | 0.017321 | 0.017268 | 0.055976 | 0.015902 | -0.005589 | 0.010609 | 0.015979 | 0.021329 | -0.010069 | 0.019487 | 21.724 | No |
| rs3846512 | 5 | 55022038 | C/T | -0.045433 | 0.008757 | 0.016547 | 0.017284 | 0.009777 | 0.015852 | -0.015858 | 0.010740 | 0.001621 | 0.021357 | 0.027553 | 0.019439 | 26.917 | No |
| rs4916664 | 5 | 88306561 | T/C | -0.043319 | 0.008566 | 0.013542 | 0.016923 | 0.014648 | 0.015502 | -0.014907 | 0.010492 | 0.013016 | 0.020910 | 0.018404 | 0.018994 | 25.574 | No |
| rs74528835 | 5 | 122028219 | G/A | -0.097937 | 0.021368 | 0.043307 | 0.042596 | 0.118188 | 0.041032 | 0.021214 | 0.025734 | -0.023151 | 0.052542 | -0.035816 | 0.050084 | 21.007 | No |
| rs56083751 | 5 | 131664638 | A/T | 0.039877 | 0.008583 | -0.001561 | 0.016903 | -0.003583 | 0.015535 | -0.013119 | 0.010518 | -0.010117 | 0.020885 | 0.038398 | 0.018987 | 21.586 | No |
| rs888678 | 5 | 134409321 | A/G | -0.039791 | 0.008438 | 0.025467 | 0.016690 | 0.008320 | 0.015667 | 0.010322 | 0.010135 | -0.041536 | 0.020468 | 0.013631 | 0.019120 | 22.238 | No |
| rs12198986 | 6 | 7720059 | A/G | 0.050642 | 0.008236 | -0.015788 | 0.016384 | 0.010015 | 0.015301 | 0.006683 | 0.009905 | 0.005181 | 0.020043 | -0.022972 | 0.018643 | 37.808 | Yes |

**Table S457:** Height $\rightarrow$ Self-rated health (74 SNPs, 30 at the stricter selection threshold) (continued)

| | | | | Exposure | | | | | | Outcome | | | | | | | |
|---|---|---|---|---|---|---|---|---|---|---|---|---|---|---|---|---|---|
| SNP | Chr | Position (bp) | EA/OA | $\hat{\gamma}_o$ | SE | $\hat{\gamma}_f$ | SE | $\hat{\gamma}_m$ | SE | $\hat{\beta}_o$ | SE | $\hat{\beta}_f$ | SE | $\hat{\beta}_m$ | SE | $F$ | Strict |
| rs41271299 | 6 | 19839415 | T/C | 0.118654 | 0.018661 | 0.001657 | 0.036630 | 0.023292 | 0.034846 | -0.015420 | 0.022458 | 0.034597 | 0.044973 | -0.028397 | 0.042440 | 40.429 | Yes |
| rs7766641 | 6 | 26184102 | A/G | -0.060900 | 0.009435 | -0.030328 | 0.018715 | 0.025731 | 0.017390 | -0.013988 | 0.011352 | 0.045929 | 0.022896 | -0.016171 | 0.021245 | 41.663 | Yes |
| rs2736171 | 6 | 31595487 | G/A | -0.044327 | 0.008623 | 0.034145 | 0.017312 | -0.026108 | 0.016122 | -0.010025 | 0.010431 | 0.004027 | 0.021302 | -0.014023 | 0.019738 | 26.425 | No |
| rs34942621 | 6 | 33646861 | T/C | -0.064512 | 0.012255 | 0.038371 | 0.024579 | 0.055010 | 0.022921 | -0.015174 | 0.014725 | 0.030165 | 0.030177 | -0.000575 | 0.028011 | 27.711 | No |
| rs2797964 | 6 | 34185755 | T/C | -0.092294 | 0.014724 | 0.031515 | 0.029688 | -0.030223 | 0.027123 | -0.001846 | 0.017794 | 0.040627 | 0.036207 | -0.021453 | 0.032947 | 39.291 | Yes |
| rs9401883 | 6 | 126797111 | G/A | 0.040676 | 0.008526 | -0.012483 | 0.017064 | 0.030332 | 0.015634 | 0.008935 | 0.010466 | 0.019386 | 0.021137 | -0.025353 | 0.019226 | 22.761 | No |
| rs6570507 | 6 | 142679572 | A/G | -0.051327 | 0.009060 | -0.051904 | 0.017839 | 0.035117 | 0.016768 | -0.011748 | 0.010900 | 0.006141 | 0.021901 | 0.015035 | 0.020475 | 32.095 | Yes |
| rs798497 | 7 | 2795957 | G/A | -0.050050 | 0.008864 | -0.022422 | 0.017634 | -0.003661 | 0.016585 | 0.009329 | 0.010706 | -0.014500 | 0.021613 | 0.008766 | 0.020232 | 31.882 | Yes |
| rs520161 | 7 | 28210660 | C/T | -0.051040 | 0.009084 | 0.008804 | 0.018014 | -0.009387 | 0.016961 | 0.009558 | 0.010910 | -0.058729 | 0.022086 | 0.053229 | 0.020647 | 31.569 | Yes |
| rs42041 | 7 | 92246744 | G/C | 0.068559 | 0.009616 | -0.010878 | 0.018930 | 0.004470 | 0.017741 | -0.008961 | 0.011551 | -0.006134 | 0.023132 | 0.024380 | 0.021575 | 50.832 | Yes |
| rs12056672 | 8 | 57177012 | A/G | 0.055769 | 0.010036 | -0.027666 | 0.019981 | 0.011443 | 0.018384 | -0.020101 | 0.012239 | 0.093287 | 0.024621 | -0.051444 | 0.022521 | 30.879 | Yes |
| rs17212354 | 8 | 74097990 | C/T | -0.056936 | 0.012416 | 0.048250 | 0.024248 | 0.056857 | 0.022805 | -0.008883 | 0.015039 | -0.001972 | 0.029812 | 0.027049 | 0.027895 | 21.029 | No |
| rs6470764 | 8 | 130725665 | T/C | -0.053513 | 0.010193 | 0.007093 | 0.020210 | 0.000017 | 0.018917 | 0.011110 | 0.012269 | -0.013716 | 0.024726 | 0.001382 | 0.023054 | 27.562 | No |
| rs733254 | 8 | 135638632 | A/C | -0.046067 | 0.009118 | 0.014804 | 0.018248 | 0.024046 | 0.017110 | 0.010730 | 0.010974 | -0.019532 | 0.022296 | 0.010618 | 0.020845 | 25.526 | No |
| rs11144688 | 9 | 78542286 | A/G | -0.064769 | 0.012761 | 0.015153 | 0.024969 | 0.008357 | 0.023520 | 0.024389 | 0.015300 | -0.058925 | 0.030551 | 0.001789 | 0.028662 | 25.761 | No |
| rs2274692 | 9 | 98224360 | G/C | 0.050500 | 0.008903 | 0.012802 | 0.017848 | -0.029045 | 0.016300 | 0.000897 | 0.010906 | -0.019732 | 0.022011 | 0.016722 | 0.019968 | 32.174 | Yes |
| rs7856267 | 9 | 99131139 | C/T | 0.059198 | 0.010707 | -0.025504 | 0.020968 | 0.000653 | 0.019514 | 0.001692 | 0.013027 | 0.039334 | 0.025851 | -0.036863 | 0.023853 | 30.569 | Yes |
| rs12156470 | 9 | 119150166 | G/T | 0.048958 | 0.010494 | -0.072819 | 0.020528 | -0.007287 | 0.019177 | -0.006052 | 0.012822 | 0.003276 | 0.025376 | 0.010969 | 0.023468 | 21.765 | No |
| rs7466269 | 9 | 133464084 | G/A | -0.043940 | 0.008575 | -0.008515 | 0.017133 | 0.030863 | 0.016120 | 0.003822 | 0.010324 | 0.003028 | 0.020985 | 0.000302 | 0.019625 | 26.257 | No |
| rs7092536 | 10 | 81131332 | C/A | -0.043210 | 0.008685 | 0.026210 | 0.017191 | -0.004988 | 0.015697 | -0.011461 | 0.010608 | 0.016427 | 0.021165 | 0.002829 | 0.019192 | 24.753 | No |
| rs10883103 | 10 | 100220280 | G/A | -0.043356 | 0.008957 | 0.053694 | 0.017822 | 0.017831 | 0.016555 | -0.018889 | 0.010958 | 0.043351 | 0.022009 | -0.007204 | 0.020248 | 23.430 | No |
| rs7952436 | 11 | 67024534 | T/C | -0.136669 | 0.014889 | 0.015404 | 0.029136 | 0.036298 | 0.027368 | -0.002491 | 0.017949 | 0.011281 | 0.035815 | -0.016454 | 0.033471 | 84.258 | Yes |
| rs11049681 | 12 | 28661655 | G/A | -0.054792 | 0.008822 | 0.050591 | 0.017538 | -0.024439 | 0.016504 | 0.001008 | 0.010604 | -0.048594 | 0.021469 | 0.036515 | 0.020105 | 38.574 | Yes |
| rs7959830 | 12 | 66347368 | T/G | -0.065009 | 0.008671 | 0.012622 | 0.017417 | -0.001016 | 0.016030 | -0.018082 | 0.010625 | 0.023952 | 0.021469 | -0.002482 | 0.019604 | 56.209 | Yes |
| rs10748128 | 12 | 69827658 | T/G | 0.040045 | 0.008696 | 0.004144 | 0.017185 | -0.010979 | 0.016188 | -0.006090 | 0.010462 | 0.011778 | 0.021096 | -0.002415 | 0.019768 | 21.206 | No |

**Table S457:** Height $\rightarrow$ Self-rated health (74 SNPs, 30 at the stricter selection threshold) (continued)

| | | | | Exposure | | | | | | Outcome | | | | | | | |
|---|---|---|---|---|---|---|---|---|---|---|---|---|---|---|---|---|---|
| SNP | Chr | Position (bp) | EA/OA | $\hat{\gamma}_o$ | SE | $\hat{\gamma}_f$ | SE | $\hat{\gamma}_m$ | SE | $\hat{\beta}_o$ | SE | $\hat{\beta}_f$ | SE | $\hat{\beta}_m$ | SE | $F$ | Strict |
| rs2072593 | 12 | 93970026 | C/T | 0.056006 | 0.010114 | 0.004051 | 0.020202 | -0.018777 | 0.018881 | -0.009620 | 0.012176 | -0.030348 | 0.024706 | 0.042333 | 0.023005 | 30.664 | Yes |
| rs12829636 | 12 | 94639322 | G/A | 0.085904 | 0.018137 | -0.078389 | 0.035423 | -0.083420 | 0.033679 | 0.025324 | 0.021891 | -0.075835 | 0.043439 | 0.004818 | 0.040960 | 22.433 | No |
| rs10778161 | 12 | 102367384 | G/A | 0.045063 | 0.009394 | -0.016912 | 0.018761 | -0.019555 | 0.017279 | -0.003518 | 0.011512 | 0.009637 | 0.023216 | 0.003542 | 0.021196 | 23.011 | No |
| rs4942901 | 13 | 50548415 | T/C | 0.055032 | 0.009617 | -0.027043 | 0.019577 | 0.003686 | 0.017854 | -0.007027 | 0.011756 | 0.012387 | 0.024185 | 0.007072 | 0.021944 | 32.745 | Yes |
| rs2295164 | 14 | 92450384 | T/C | -0.047776 | 0.008496 | 0.041482 | 0.016798 | -0.001718 | 0.015497 | -0.004840 | 0.010454 | 0.000412 | 0.020829 | 0.005751 | 0.019001 | 31.622 | Yes |
| rs12592845 | 15 | 48684958 | T/C | -0.067784 | 0.014536 | 0.022943 | 0.028821 | 0.039249 | 0.026937 | -0.030050 | 0.017479 | 0.043716 | 0.035240 | 0.006199 | 0.032756 | 21.745 | No |
| rs35874463 | 15 | 67457698 | G/A | 0.080600 | 0.017213 | 0.001369 | 0.035040 | 0.012272 | 0.033075 | -0.002061 | 0.020693 | 0.043861 | 0.042636 | -0.055194 | 0.040043 | 21.926 | No |
| rs5742915 | 15 | 74336633 | C/T | 0.039501 | 0.008262 | -0.007920 | 0.016312 | -0.002092 | 0.015112 | 0.001849 | 0.009972 | 0.033173 | 0.019984 | -0.018013 | 0.018452 | 22.858 | No |
| rs4842838 | 15 | 84582124 | T/G | 0.056720 | 0.008263 | 0.015479 | 0.016357 | -0.026576 | 0.015346 | 0.008177 | 0.009945 | -0.033204 | 0.020032 | 0.013111 | 0.018713 | 47.119 | Yes |
| rs1516796 | 15 | 89353798 | A/C | 0.039288 | 0.008578 | -0.001272 | 0.016858 | -0.009328 | 0.015517 | 0.005841 | 0.010506 | 0.006845 | 0.020829 | -0.019557 | 0.019014 | 20.977 | No |
| rs28407189 | 15 | 89400680 | G/A | -0.138346 | 0.023735 | 0.047370 | 0.048157 | -0.080222 | 0.045666 | 0.003383 | 0.028546 | -0.070874 | 0.059086 | 0.074705 | 0.055594 | 33.975 | Yes |
| rs12148547 | 15 | 89446301 | A/G | -0.047538 | 0.009420 | 0.054422 | 0.018609 | -0.003463 | 0.017088 | 0.027264 | 0.011485 | -0.017187 | 0.022967 | -0.035440 | 0.020948 | 25.467 | No |
| rs2871865 | 15 | 99194896 | G/C | -0.075896 | 0.012901 | 0.012448 | 0.025747 | 0.012762 | 0.023822 | -0.023076 | 0.015546 | -0.028101 | 0.031380 | 0.063257 | 0.028961 | 34.609 | Yes |
| rs72755233 | 15 | 100692953 | A/G | -0.067792 | 0.012990 | 0.013854 | 0.025788 | -0.057035 | 0.024164 | 0.013884 | 0.015627 | -0.031716 | 0.031619 | -0.011350 | 0.029527 | 27.236 | No |
| rs78008686 | 16 | 71455088 | T/C | 0.096667 | 0.019265 | -0.143425 | 0.037455 | -0.004307 | 0.035298 | -0.033182 | 0.023263 | 0.076928 | 0.045933 | -0.027247 | 0.043028 | 25.178 | No |
| rs542939 | 17 | 27889986 | C/T | 0.046985 | 0.008690 | -0.024395 | 0.017121 | -0.006971 | 0.015956 | 0.003580 | 0.010459 | 0.003627 | 0.021030 | -0.007489 | 0.019475 | 29.233 | No |
| rs7405472 | 17 | 43222942 | C/G | -0.044347 | 0.009106 | 0.002892 | 0.018116 | 0.025140 | 0.016732 | -0.014096 | 0.011144 | -0.004481 | 0.022335 | 0.005065 | 0.020461 | 23.718 | No |
| rs9905385 | 17 | 59498250 | G/A | -0.063253 | 0.009021 | 0.017280 | 0.017817 | 0.008655 | 0.016324 | 0.007457 | 0.011048 | 0.008472 | 0.022001 | -0.012203 | 0.019993 | 49.165 | Yes |
| rs2854201 | 17 | 61947754 | A/G | 0.053546 | 0.009413 | -0.002523 | 0.018641 | -0.004038 | 0.017185 | -0.017540 | 0.011481 | -0.007154 | 0.022907 | 0.053740 | 0.020940 | 32.359 | Yes |
| rs35699973 | 18 | 20726731 | A/G | 0.059643 | 0.010361 | -0.014914 | 0.020965 | 0.038472 | 0.019123 | 0.002253 | 0.012576 | -0.009347 | 0.025695 | -0.009042 | 0.023339 | 33.137 | Yes |
| rs6054427 | 20 | 6635266 | A/G | -0.047730 | 0.008766 | 0.028634 | 0.017591 | -0.028130 | 0.016171 | -0.012197 | 0.010760 | 0.016018 | 0.021741 | 0.006511 | 0.019810 | 29.647 | No |
| rs143384 | 20 | 34025756 | G/A | 0.068549 | 0.008393 | 0.024968 | 0.016895 | 0.015584 | 0.015716 | -0.013659 | 0.010096 | -0.005876 | 0.020667 | 0.041035 | 0.019182 | 66.706 | Yes |
| rs3827339 | 22 | 33113688 | C/A | -0.052710 | 0.011359 | 0.030721 | 0.022258 | 0.022464 | 0.020529 | 0.014339 | 0.013830 | -0.015143 | 0.027440 | -0.014426 | 0.025146 | 21.533 | No |
| rs112004665 | 22 | 43637078 | T/C | -0.068016 | 0.013478 | 0.052076 | 0.026973 | 0.074933 | 0.024873 | 0.012049 | 0.016380 | 0.071029 | 0.033077 | -0.106679 | 0.030414 | 25.467 | No |

**Table S458:** Height $\rightarrow$ Subjective well-being (74 SNPs, 30 at the stricter selection threshold)

| | | | | Exposure | | | | | | Outcome | | | | | | | |
|---|---|---|---|---|---|---|---|---|---|---|---|---|---|---|---|---|---|
| SNP | Chr | Position (bp) | EA/OA | $\hat{\gamma}_o$ | SE | $\hat{\gamma}_f$ | SE | $\hat{\gamma}_m$ | SE | $\hat{\beta}_o$ | SE | $\hat{\beta}_f$ | SE | $\hat{\beta}_m$ | SE | $F$ | Strict |
| rs721651 | 1 | 41563329 | C/A | -0.060690 | 0.010260 | 0.021075 | 0.020269 | 0.009006 | 0.018653 | 0.002337 | 0.019997 | 0.063887 | 0.039686 | -0.051669 | 0.036665 | 34.990 | Yes |
| rs945748 | 1 | 103483514 | T/C | -0.043491 | 0.008968 | 0.032649 | 0.017922 | 0.007728 | 0.016822 | -0.002054 | 0.017538 | -0.000393 | 0.035105 | 0.005253 | 0.032975 | 23.518 | No |
| rs61806196 | 1 | 119439951 | T/C | -0.108824 | 0.023418 | 0.122363 | 0.044189 | 0.012165 | 0.042512 | 0.006930 | 0.045930 | -0.048663 | 0.089884 | 0.019636 | 0.085952 | 21.595 | No |
| rs60077625 | 1 | 172098794 | A/G | 0.042251 | 0.009131 | 0.001804 | 0.017959 | -0.006785 | 0.016514 | 0.000991 | 0.018206 | -0.026976 | 0.035184 | 0.021851 | 0.032157 | 21.411 | No |
| rs12048049 | 1 | 218597297 | G/C | 0.048280 | 0.009447 | 0.001287 | 0.018748 | -0.017350 | 0.017264 | -0.013072 | 0.018766 | 0.005649 | 0.036874 | 0.003794 | 0.033722 | 26.118 | No |
| rs6720580 | 2 | 25270433 | C/T | 0.048594 | 0.008610 | -0.012745 | 0.017340 | -0.013117 | 0.015801 | -0.005664 | 0.017006 | -0.009167 | 0.033881 | 0.019736 | 0.030837 | 31.854 | Yes |
| rs3791679 | 2 | 56096892 | G/A | -0.072348 | 0.009832 | 0.016294 | 0.019742 | -0.021444 | 0.018310 | -0.010099 | 0.018848 | 0.014171 | 0.038019 | 0.001875 | 0.035435 | 54.146 | Yes |
| rs114707893 | 2 | 97566051 | T/C | -0.136710 | 0.026858 | 0.077278 | 0.052821 | 0.043739 | 0.049385 | 0.016404 | 0.052466 | 0.163225 | 0.102154 | -0.225090 | 0.096865 | 25.909 | No |
| rs921968 | 2 | 219272294 | T/G | 0.041795 | 0.008377 | -0.035530 | 0.016719 | 0.006683 | 0.015546 | -0.013082 | 0.016277 | -0.024488 | 0.032372 | 0.042764 | 0.030173 | 24.893 | No |
| rs55733211 | 2 | 220177603 | A/G | -0.156139 | 0.029340 | 0.085349 | 0.058089 | 0.045943 | 0.054644 | 0.038483 | 0.056693 | -0.193416 | 0.116466 | 0.142535 | 0.112102 | 28.321 | No |
| rs34855814 | 2 | 239795107 | T/C | -0.039908 | 0.008320 | 0.040431 | 0.016253 | 0.024668 | 0.015312 | -0.002159 | 0.016221 | -0.051000 | 0.031998 | 0.058166 | 0.030185 | 23.008 | No |
| rs2012641 | 3 | 37945154 | T/C | 0.054520 | 0.011421 | -0.023254 | 0.022455 | -0.060421 | 0.020938 | -0.023593 | 0.022069 | -0.003933 | 0.042681 | 0.046538 | 0.039979 | 22.788 | No |
| rs2564923 | 3 | 53103262 | G/A | -0.042782 | 0.008706 | 0.009493 | 0.017220 | 0.007710 | 0.015770 | 0.015683 | 0.017182 | 0.001697 | 0.033725 | -0.017448 | 0.030857 | 24.148 | No |
| rs6764764 | 3 | 134331167 | T/C | -0.041979 | 0.008785 | 0.006804 | 0.017523 | 0.036372 | 0.016148 | -0.008945 | 0.017366 | 0.020966 | 0.034009 | 0.019198 | 0.031441 | 22.834 | No |
| rs1344672 | 3 | 141125705 | G/C | 0.059563 | 0.008262 | 0.014313 | 0.016500 | 0.033567 | 0.015636 | -0.029307 | 0.015975 | 0.002143 | 0.032236 | 0.048538 | 0.030673 | 51.974 | Yes |
| rs764129 | 3 | 185547917 | T/C | 0.045099 | 0.008705 | -0.031237 | 0.017467 | -0.001044 | 0.015884 | 0.010691 | 0.017043 | -0.053656 | 0.033932 | 0.028976 | 0.030998 | 26.841 | No |
| rs13103931 | 4 | 17892400 | G/T | -0.073771 | 0.012267 | -0.018240 | 0.024278 | -0.002452 | 0.022291 | -0.019915 | 0.024520 | -0.016768 | 0.047238 | 0.056136 | 0.043725 | 36.166 | Yes |
| rs17720753 | 4 | 145578667 | C/T | 0.053938 | 0.008346 | -0.001731 | 0.016435 | 0.000215 | 0.015435 | -0.016148 | 0.016236 | -0.022011 | 0.032570 | 0.053692 | 0.030383 | 41.767 | Yes |
| rs35568075 | 4 | 172998242 | G/A | -0.040303 | 0.008647 | 0.017321 | 0.017268 | 0.055976 | 0.015902 | 0.005778 | 0.017095 | 0.030352 | 0.033452 | -0.033605 | 0.031081 | 21.724 | No |
| rs3846512 | 5 | 55022038 | C/T | -0.045433 | 0.008757 | 0.016547 | 0.017284 | 0.009777 | 0.015852 | 0.004100 | 0.017226 | -0.022178 | 0.033660 | 0.000559 | 0.030998 | 26.917 | No |
| rs4916664 | 5 | 88306561 | T/C | -0.043319 | 0.008566 | 0.013542 | 0.016923 | 0.014648 | 0.015502 | -0.022194 | 0.016991 | 0.038347 | 0.033029 | 0.006770 | 0.029986 | 25.574 | No |
| rs74528835 | 5 | 122028219 | G/A | -0.097937 | 0.021368 | 0.043307 | 0.042596 | 0.118188 | 0.041032 | 0.006469 | 0.040806 | 0.065688 | 0.083050 | -0.076511 | 0.079324 | 21.007 | No |
| rs56083751 | 5 | 131664638 | A/T | 0.039877 | 0.008583 | -0.001561 | 0.016903 | -0.003583 | 0.015535 | 0.001391 | 0.016926 | -0.008914 | 0.033269 | -0.002422 | 0.030645 | 21.586 | No |
| rs888678 | 5 | 134409321 | A/G | -0.039791 | 0.008438 | 0.025467 | 0.016690 | 0.008320 | 0.015667 | 0.010570 | 0.016414 | 0.025971 | 0.032207 | -0.039059 | 0.030611 | 22.238 | No |
| rs12198986 | 6 | 7720059 | A/G | 0.050642 | 0.008236 | -0.015788 | 0.016384 | 0.010015 | 0.015301 | 0.002675 | 0.015850 | 0.018211 | 0.031482 | -0.022506 | 0.029551 | 37.808 | Yes |

**Table S458:** Height $\rightarrow$ Subjective well-being (74 SNPs, 30 at the stricter selection threshold) (continued)

| | | | | Exposure | | | | | | Outcome | | | | | | | |
|---|---|---|---|---|---|---|---|---|---|---|---|---|---|---|---|---|---|
| SNP | Chr | Position (bp) | EA/OA | $\hat{\gamma}_o$ | SE | $\hat{\gamma}_f$ | SE | $\hat{\gamma}_m$ | SE | $\hat{\beta}_o$ | SE | $\hat{\beta}_f$ | SE | $\hat{\beta}_m$ | SE | $F$ | Strict |
| rs41271299 | 6 | 19839415 | T/C | 0.118654 | 0.018661 | 0.001657 | 0.036630 | 0.023292 | 0.034846 | 0.020509 | 0.036234 | -0.021177 | 0.071898 | -0.032759 | 0.068833 | 40.429 | Yes |
| rs7766641 | 6 | 26184102 | A/G | -0.060900 | 0.009435 | -0.030328 | 0.018715 | 0.025731 | 0.017390 | -0.025157 | 0.018317 | 0.001534 | 0.036213 | 0.026608 | 0.033611 | 41.663 | Yes |
| rs2736171 | 6 | 31595487 | G/A | -0.044327 | 0.008623 | 0.034145 | 0.017312 | -0.026108 | 0.016122 | 0.005712 | 0.016886 | -0.024499 | 0.033642 | -0.005803 | 0.031307 | 26.425 | No |
| rs34942621 | 6 | 33646861 | T/C | -0.064512 | 0.012255 | 0.038371 | 0.024579 | 0.055010 | 0.022921 | -0.033004 | 0.023343 | -0.015725 | 0.046750 | 0.058662 | 0.043745 | 27.711 | No |
| rs2797964 | 6 | 34185755 | T/C | -0.092294 | 0.014724 | 0.031515 | 0.029688 | -0.030223 | 0.027123 | 0.012206 | 0.028471 | -0.022568 | 0.057136 | 0.014517 | 0.053064 | 39.291 | Yes |
| rs9401883 | 6 | 126797111 | G/A | 0.040676 | 0.008526 | -0.012483 | 0.017064 | 0.030332 | 0.015634 | 0.014546 | 0.016863 | -0.022513 | 0.033639 | -0.008014 | 0.030976 | 22.761 | No |
| rs6570507 | 6 | 142679572 | A/G | -0.051327 | 0.009060 | -0.051904 | 0.017839 | 0.035117 | 0.016768 | 0.032757 | 0.017471 | 0.012639 | 0.034596 | -0.067258 | 0.032713 | 32.095 | Yes |
| rs798497 | 7 | 2795957 | G/A | -0.050050 | 0.008864 | -0.022422 | 0.017634 | -0.003661 | 0.016585 | 0.024770 | 0.017343 | -0.057869 | 0.034579 | 0.017964 | 0.032433 | 31.882 | Yes |
| rs520161 | 7 | 28210660 | C/T | -0.051040 | 0.009084 | 0.008804 | 0.018014 | -0.009387 | 0.016961 | 0.009226 | 0.017503 | -0.012657 | 0.035272 | 0.003771 | 0.033136 | 31.569 | Yes |
| rs42041 | 7 | 92246744 | G/C | 0.068559 | 0.009616 | -0.010878 | 0.018930 | 0.004470 | 0.017741 | 0.003554 | 0.018517 | 0.003464 | 0.036698 | -0.004010 | 0.034662 | 50.832 | Yes |
| rs12056672 | 8 | 57177012 | A/G | 0.055769 | 0.010036 | -0.027666 | 0.019981 | 0.011443 | 0.018384 | -0.006002 | 0.019707 | 0.001907 | 0.039260 | 0.021036 | 0.036552 | 30.879 | Yes |
| rs17212354 | 8 | 74097990 | C/T | -0.056936 | 0.012416 | 0.048250 | 0.024248 | 0.056857 | 0.022805 | 0.024015 | 0.024282 | 0.008937 | 0.048433 | -0.059524 | 0.045881 | 21.029 | No |
| rs6470764 | 8 | 130725665 | T/C | -0.053513 | 0.010193 | 0.007093 | 0.020210 | 0.000017 | 0.018917 | -0.018406 | 0.019698 | -0.013387 | 0.039911 | 0.047059 | 0.037583 | 27.562 | No |
| rs733254 | 8 | 135638632 | A/C | -0.046067 | 0.009118 | 0.014804 | 0.018248 | 0.024046 | 0.017110 | -0.000195 | 0.017644 | 0.065662 | 0.035660 | -0.071091 | 0.033606 | 25.526 | No |
| rs11144688 | 9 | 78542286 | A/G | -0.064769 | 0.012761 | 0.015153 | 0.024969 | 0.008357 | 0.023520 | 0.021426 | 0.024690 | -0.024645 | 0.047969 | -0.033703 | 0.045041 | 25.761 | No |
| rs2274692 | 9 | 98224360 | G/C | 0.050500 | 0.008903 | 0.012802 | 0.017848 | -0.029045 | 0.016300 | -0.017710 | 0.017554 | -0.006624 | 0.035397 | 0.035331 | 0.032336 | 32.174 | Yes |
| rs7856267 | 9 | 99131139 | C/T | 0.059198 | 0.010707 | -0.025504 | 0.020968 | 0.000653 | 0.019514 | -0.019058 | 0.021098 | 0.042435 | 0.040739 | -0.007599 | 0.038210 | 30.569 | Yes |
| rs12156470 | 9 | 119150166 | G/T | 0.048958 | 0.010494 | -0.072819 | 0.020528 | -0.007287 | 0.019177 | -0.017309 | 0.020855 | 0.024616 | 0.041253 | 0.013184 | 0.038486 | 21.765 | No |
| rs7466269 | 9 | 133464084 | G/A | -0.043940 | 0.008575 | -0.008515 | 0.017133 | 0.030863 | 0.016120 | -0.024860 | 0.016539 | 0.078905 | 0.033494 | -0.022522 | 0.031572 | 26.257 | No |
| rs7092536 | 10 | 81131332 | C/A | -0.043210 | 0.008685 | 0.026210 | 0.017191 | -0.004988 | 0.015697 | -0.015541 | 0.017123 | -0.026966 | 0.033549 | 0.048679 | 0.030826 | 24.753 | No |
| rs10883103 | 10 | 100220280 | G/A | -0.043356 | 0.008957 | 0.053694 | 0.017822 | 0.017831 | 0.016555 | -0.030506 | 0.017673 | 0.054321 | 0.034635 | -0.005234 | 0.032383 | 23.430 | No |
| rs7952436 | 11 | 67024534 | T/C | -0.136669 | 0.014889 | 0.015404 | 0.029136 | 0.036298 | 0.027368 | 0.002159 | 0.028481 | 0.046783 | 0.055408 | -0.028344 | 0.053391 | 84.258 | Yes |
| rs11049681 | 12 | 28661655 | G/A | -0.054792 | 0.008822 | 0.050591 | 0.017538 | -0.024439 | 0.016504 | 0.029566 | 0.017047 | -0.045236 | 0.033699 | -0.021307 | 0.031811 | 38.574 | Yes |
| rs7959830 | 12 | 66347368 | T/G | -0.065009 | 0.008671 | 0.012622 | 0.017417 | -0.001016 | 0.016030 | -0.006283 | 0.017236 | -0.030690 | 0.034464 | 0.036530 | 0.031816 | 56.209 | Yes |
| rs10748128 | 12 | 69827658 | T/G | 0.040045 | 0.008696 | 0.004144 | 0.017185 | -0.010979 | 0.016188 | 0.025220 | 0.016918 | 0.055491 | 0.033673 | -0.101242 | 0.031872 | 21.206 | No |

**Table S458:** Height $\rightarrow$ Subjective well-being (74 SNPs, 30 at the stricter selection threshold) (continued)

| | | | | Exposure | | | | | | Outcome | | | | | | | |
|---|---|---|---|---|---|---|---|---|---|---|---|---|---|---|---|---|---|
| SNP | Chr | Position (bp) | EA/OA | $\hat{\gamma}_o$ | SE | $\hat{\gamma}_f$ | SE | $\hat{\gamma}_m$ | SE | $\hat{\beta}_o$ | SE | $\hat{\beta}_f$ | SE | $\hat{\beta}_m$ | SE | $F$ | Strict |
| rs2072593 | 12 | 93970026 | C/T | 0.056006 | 0.010114 | 0.004051 | 0.020202 | -0.018777 | 0.018881 | 0.008077 | 0.019693 | -0.048174 | 0.039447 | 0.017131 | 0.037245 | 30.664 | Yes |
| rs12829636 | 12 | 94639322 | G/A | 0.085904 | 0.018137 | -0.078389 | 0.035423 | -0.083420 | 0.033679 | -0.001494 | 0.034334 | 0.090774 | 0.067470 | -0.086549 | 0.063213 | 22.433 | No |
| rs10778161 | 12 | 102367384 | G/A | 0.045063 | 0.009394 | -0.016912 | 0.018761 | -0.019555 | 0.017279 | 0.010461 | 0.018570 | 0.021139 | 0.037015 | -0.045896 | 0.034098 | 23.011 | No |
| rs4942901 | 13 | 50548415 | T/C | 0.055032 | 0.009617 | -0.027043 | 0.019577 | 0.003686 | 0.017854 | 0.016789 | 0.018993 | -0.040450 | 0.038615 | 0.020765 | 0.035141 | 32.745 | Yes |
| rs2295164 | 14 | 92450384 | T/C | -0.047776 | 0.008496 | 0.041482 | 0.016798 | -0.001718 | 0.015497 | -0.013720 | 0.016891 | 0.012795 | 0.032775 | 0.010932 | 0.030124 | 31.622 | Yes |
| rs12592845 | 15 | 48684958 | T/C | -0.067784 | 0.014536 | 0.022943 | 0.028821 | 0.039249 | 0.026937 | -0.021772 | 0.028193 | 0.041109 | 0.056383 | 0.013549 | 0.052696 | 21.745 | No |
| rs35874463 | 15 | 67457698 | G/A | 0.080600 | 0.017213 | 0.001369 | 0.035040 | 0.012272 | 0.033075 | -0.031578 | 0.033526 | 0.069586 | 0.066597 | -0.025314 | 0.063719 | 21.926 | No |
| rs5742915 | 15 | 74336633 | C/T | 0.039501 | 0.008262 | -0.007920 | 0.016312 | -0.002092 | 0.015112 | 0.038677 | 0.016035 | -0.062806 | 0.032027 | -0.007323 | 0.029812 | 22.858 | No |
| rs4842838 | 15 | 84582124 | T/G | 0.056720 | 0.008263 | 0.015479 | 0.016357 | -0.026576 | 0.015346 | 0.004700 | 0.015972 | -0.019466 | 0.031712 | 0.003638 | 0.029954 | 47.119 | Yes |
| rs1516796 | 15 | 89353798 | A/C | 0.039288 | 0.008578 | -0.001272 | 0.016858 | -0.009328 | 0.015517 | 0.008888 | 0.016914 | -0.034283 | 0.032565 | 0.011052 | 0.030544 | 20.977 | No |
| rs28407189 | 15 | 89400680 | G/A | -0.138346 | 0.023735 | 0.047370 | 0.048157 | -0.080222 | 0.045666 | 0.010567 | 0.046429 | -0.009714 | 0.093459 | 0.009618 | 0.087757 | 33.975 | Yes |
| rs12148547 | 15 | 89446301 | A/G | -0.047538 | 0.009420 | 0.054422 | 0.018609 | -0.003463 | 0.017088 | 0.018300 | 0.018395 | -0.008553 | 0.036400 | -0.024299 | 0.033450 | 25.467 | No |
| rs2871865 | 15 | 99194896 | G/C | -0.075896 | 0.012901 | 0.012448 | 0.025747 | 0.012762 | 0.023822 | -0.030387 | 0.024800 | 0.058507 | 0.050495 | -0.003554 | 0.047390 | 34.609 | Yes |
| rs72755233 | 15 | 100692953 | A/G | -0.067792 | 0.012990 | 0.013854 | 0.025788 | -0.057035 | 0.024164 | 0.009032 | 0.024949 | -0.001863 | 0.049808 | -0.022321 | 0.047573 | 27.236 | No |
| rs78008686 | 16 | 71455088 | T/C | 0.096667 | 0.019265 | -0.143425 | 0.037455 | -0.004307 | 0.035298 | -0.070168 | 0.037721 | 0.165401 | 0.072262 | -0.062267 | 0.067243 | 25.178 | No |
| rs542939 | 17 | 27889986 | C/T | 0.046985 | 0.008690 | -0.024395 | 0.017121 | -0.006971 | 0.015956 | 0.001512 | 0.016730 | 0.017692 | 0.032970 | -0.021101 | 0.030697 | 29.233 | No |
| rs7405472 | 17 | 43222942 | C/G | -0.044347 | 0.009106 | 0.002892 | 0.018116 | 0.025140 | 0.016732 | 0.009709 | 0.017814 | -0.018084 | 0.035009 | 0.009767 | 0.032575 | 23.718 | No |
| rs9905385 | 17 | 59498250 | G/A | -0.063253 | 0.009021 | 0.017280 | 0.017817 | 0.008655 | 0.016324 | 0.029636 | 0.017925 | -0.029853 | 0.034123 | -0.021996 | 0.031382 | 49.165 | Yes |
| rs2854201 | 17 | 61947754 | A/G | 0.053546 | 0.009413 | -0.002523 | 0.018641 | -0.004038 | 0.017185 | -0.000111 | 0.018572 | -0.009293 | 0.036078 | 0.004613 | 0.033451 | 32.359 | Yes |
| rs35699973 | 18 | 20726731 | A/G | 0.059643 | 0.010361 | -0.014914 | 0.020965 | 0.038472 | 0.019123 | 0.004629 | 0.020648 | 0.089587 | 0.040630 | -0.075614 | 0.037059 | 33.137 | Yes |
| rs6054427 | 20 | 6635266 | A/G | -0.047730 | 0.008766 | 0.028634 | 0.017591 | -0.028130 | 0.016171 | 0.013695 | 0.017457 | -0.009805 | 0.034322 | -0.016666 | 0.031463 | 29.647 | No |
| rs143384 | 20 | 34025756 | G/A | 0.068549 | 0.008393 | 0.024968 | 0.016895 | 0.015584 | 0.015716 | -0.026095 | 0.016279 | -0.003333 | 0.032648 | 0.056607 | 0.030609 | 66.706 | Yes |
| rs3827339 | 22 | 33113688 | C/A | -0.052710 | 0.011359 | 0.030721 | 0.022258 | 0.022464 | 0.020529 | -0.020055 | 0.022625 | 0.012496 | 0.043245 | 0.006493 | 0.039709 | 21.533 | No |
| rs112004665 | 22 | 43637078 | T/C | -0.068016 | 0.013478 | 0.052076 | 0.026973 | 0.074933 | 0.024873 | 0.029172 | 0.026456 | -0.000897 | 0.052381 | -0.070991 | 0.049382 | 25.467 | No |

**Table S459:** Height $\rightarrow$ Systolic blood pressure (74 SNPs, 30 at the stricter selection threshold)

| | | | | Exposure | | | | | | Outcome | | | | | | | |
|---|---|---|---|---|---|---|---|---|---|---|---|---|---|---|---|---|---|
| SNP | Chr | Position (bp) | EA/OA | $\hat{\gamma}_o$ | SE | $\hat{\gamma}_f$ | SE | $\hat{\gamma}_m$ | SE | $\hat{\beta}_o$ | SE | $\hat{\beta}_f$ | SE | $\hat{\beta}_m$ | SE | $F$ | Strict |
| rs721651 | 1 | 41563329 | C/A | -0.060690 | 0.010260 | 0.021075 | 0.020269 | 0.009006 | 0.018653 | 0.014789 | 0.012431 | -0.025495 | 0.025093 | 0.018786 | 0.022994 | 34.990 | Yes |
| rs945748 | 1 | 103483514 | T/C | -0.043491 | 0.008968 | 0.032649 | 0.017922 | 0.007728 | 0.016822 | -0.004620 | 0.010821 | 0.000443 | 0.022045 | 0.016365 | 0.020606 | 23.518 | No |
| rs61806196 | 1 | 119439951 | T/C | -0.108824 | 0.023418 | 0.122363 | 0.044189 | 0.012165 | 0.042512 | 0.052440 | 0.028185 | -0.104393 | 0.054110 | 0.005506 | 0.051847 | 21.595 | No |
| rs60077625 | 1 | 172098794 | A/G | 0.042251 | 0.009131 | 0.001804 | 0.017959 | -0.006785 | 0.016514 | 0.000969 | 0.011159 | 0.005130 | 0.022336 | 0.010764 | 0.020344 | 21.411 | No |
| rs12048049 | 1 | 218597297 | G/C | 0.048280 | 0.009447 | 0.001287 | 0.018748 | -0.017350 | 0.017264 | 0.005889 | 0.011504 | -0.014741 | 0.023253 | -0.012576 | 0.021304 | 26.118 | No |
| rs6720580 | 2 | 25270433 | C/T | 0.048594 | 0.008610 | -0.012745 | 0.017340 | -0.013117 | 0.015801 | 0.007458 | 0.010539 | -0.024766 | 0.021410 | 0.029964 | 0.019411 | 31.854 | Yes |
| rs3791679 | 2 | 56096892 | G/A | -0.072348 | 0.009832 | 0.016294 | 0.019742 | -0.021444 | 0.018310 | 0.001362 | 0.011819 | -0.002154 | 0.024298 | 0.025059 | 0.022462 | 54.146 | Yes |
| rs114707893 | 2 | 97566051 | T/C | -0.136710 | 0.026858 | 0.077278 | 0.052821 | 0.043739 | 0.049385 | 0.104880 | 0.032194 | -0.006543 | 0.064888 | -0.123302 | 0.060209 | 25.909 | No |
| rs921968 | 2 | 219272294 | T/G | 0.041795 | 0.008377 | -0.035530 | 0.016719 | 0.006683 | 0.015546 | -0.015771 | 0.010077 | 0.011731 | 0.020581 | 0.012228 | 0.019081 | 24.893 | No |
| rs55733211 | 2 | 220177603 | A/G | -0.156139 | 0.029340 | 0.085349 | 0.058089 | 0.045943 | 0.054644 | 0.059798 | 0.035485 | -0.068860 | 0.071832 | -0.031914 | 0.067321 | 28.321 | No |
| rs34855814 | 2 | 239795107 | T/C | -0.039908 | 0.008320 | 0.040431 | 0.016253 | 0.024668 | 0.015312 | 0.009186 | 0.010030 | -0.000445 | 0.020059 | -0.025307 | 0.018803 | 23.008 | No |
| rs2012641 | 3 | 37945154 | T/C | 0.054520 | 0.011421 | -0.023254 | 0.022455 | -0.060421 | 0.020938 | 0.000899 | 0.013837 | -0.015639 | 0.027813 | 0.011005 | 0.025743 | 22.788 | No |
| rs2564923 | 3 | 53103262 | G/A | -0.042782 | 0.008706 | 0.009493 | 0.017220 | 0.007710 | 0.015770 | 0.001848 | 0.010607 | 0.012993 | 0.021337 | 0.001917 | 0.019416 | 24.148 | No |
| rs6764764 | 3 | 134331167 | T/C | -0.041979 | 0.008785 | 0.006804 | 0.017523 | 0.036372 | 0.016148 | 0.016241 | 0.010717 | -0.042315 | 0.021727 | 0.025930 | 0.019892 | 22.834 | No |
| rs1344672 | 3 | 141125705 | G/C | 0.059563 | 0.008262 | 0.014313 | 0.016500 | 0.033567 | 0.015636 | 0.003944 | 0.009934 | -0.041004 | 0.020308 | 0.037665 | 0.019154 | 51.974 | Yes |
| rs764129 | 3 | 185547917 | T/C | 0.045099 | 0.008705 | -0.031237 | 0.017467 | -0.001044 | 0.015884 | 0.009250 | 0.010669 | -0.018105 | 0.021656 | 0.000798 | 0.019569 | 26.841 | No |
| rs13103931 | 4 | 17892400 | G/T | -0.073771 | 0.012267 | -0.018240 | 0.024278 | -0.002452 | 0.022291 | 0.023300 | 0.014892 | 0.005542 | 0.029965 | -0.007760 | 0.027464 | 36.166 | Yes |
| rs17720753 | 4 | 145578667 | C/T | 0.053938 | 0.008346 | -0.001731 | 0.016435 | 0.000215 | 0.015435 | 0.014168 | 0.010017 | -0.014190 | 0.020272 | -0.017900 | 0.018959 | 41.767 | Yes |
| rs35568075 | 4 | 172998242 | G/A | -0.040303 | 0.008647 | 0.017321 | 0.017268 | 0.055976 | 0.015902 | 0.009830 | 0.010560 | -0.005533 | 0.021412 | -0.017638 | 0.019593 | 21.724 | No |
| rs3846512 | 5 | 55022038 | C/T | -0.045433 | 0.008757 | 0.016547 | 0.017284 | 0.009777 | 0.015852 | 0.008760 | 0.010691 | -0.007751 | 0.021443 | 0.000137 | 0.019559 | 26.917 | No |
| rs4916664 | 5 | 88306561 | T/C | -0.043319 | 0.008566 | 0.013542 | 0.016923 | 0.014648 | 0.015502 | -0.006993 | 0.010456 | 0.004496 | 0.020996 | 0.014647 | 0.019102 | 25.574 | No |
| rs74528835 | 5 | 122028219 | G/A | -0.097937 | 0.021368 | 0.043307 | 0.042596 | 0.118188 | 0.041032 | 0.041103 | 0.025618 | -0.013505 | 0.052812 | -0.070016 | 0.050362 | 21.007 | No |
| rs56083751 | 5 | 131664638 | A/T | 0.039877 | 0.008583 | -0.001561 | 0.016903 | -0.003583 | 0.015535 | 0.012273 | 0.010479 | -0.019037 | 0.020987 | -0.012315 | 0.019099 | 21.586 | No |
| rs888678 | 5 | 134409321 | A/G | -0.039791 | 0.008438 | 0.025467 | 0.016690 | 0.008320 | 0.015667 | 0.012397 | 0.010130 | -0.005458 | 0.020567 | -0.006459 | 0.019228 | 22.238 | No |
| rs12198986 | 6 | 7720059 | A/G | 0.050642 | 0.008236 | -0.015788 | 0.016384 | 0.010015 | 0.015301 | 0.019977 | 0.009900 | 0.013350 | 0.020157 | -0.036050 | 0.018768 | 37.808 | Yes |

**Table S459:** Height → Systolic blood pressure (74 SNPs, 30 at the stricter selection threshold) (continued)

| | | | | Exposure | | | | | | Outcome | | | | | | | |
|---|---|---|---|---|---|---|---|---|---|---|---|---|---|---|---|---|---|
| SNP | Chr | Position (bp) | EA/OA | $\hat{\gamma}_o$ | SE | $\hat{\gamma}_f$ | SE | $\hat{\gamma}_m$ | SE | $\hat{\beta}_o$ | SE | $\hat{\beta}_f$ | SE | $\hat{\beta}_m$ | SE | $F$ | Strict |
| rs41271299 | 6 | 19839415 | T/C | 0.118654 | 0.018661 | 0.001657 | 0.036630 | 0.023292 | 0.034846 | -0.004388 | 0.022426 | -0.015158 | 0.045115 | 0.006675 | 0.042601 | 40.429 | Yes |
| rs7766641 | 6 | 26184102 | A/G | -0.060900 | 0.009435 | -0.030328 | 0.018715 | 0.025731 | 0.017390 | 0.007974 | 0.011350 | -0.009289 | 0.023009 | -0.023934 | 0.021361 | 41.663 | Yes |
| rs2736171 | 6 | 31595487 | G/A | -0.044327 | 0.008623 | 0.034145 | 0.017312 | -0.026108 | 0.016122 | 0.022157 | 0.010411 | -0.020845 | 0.021423 | 0.012231 | 0.019865 | 26.425 | No |
| rs34942621 | 6 | 33646861 | T/C | -0.064512 | 0.012255 | 0.038371 | 0.024579 | 0.055010 | 0.022921 | 0.010146 | 0.014720 | 0.004275 | 0.030414 | -0.021658 | 0.028198 | 27.711 | No |
| rs2797964 | 6 | 34185755 | T/C | -0.092294 | 0.014724 | 0.031515 | 0.029688 | -0.030223 | 0.027123 | 0.000089 | 0.017765 | 0.021643 | 0.036378 | -0.039321 | 0.033169 | 39.291 | Yes |
| rs9401883 | 6 | 126797111 | G/A | 0.040676 | 0.008526 | -0.012483 | 0.017064 | 0.030332 | 0.015634 | -0.008282 | 0.010425 | 0.044759 | 0.021215 | -0.018898 | 0.019335 | 22.761 | No |
| rs6570507 | 6 | 142679572 | A/G | -0.051327 | 0.009060 | -0.051904 | 0.017839 | 0.035117 | 0.016768 | -0.011756 | 0.010903 | 0.001154 | 0.022011 | 0.013250 | 0.020598 | 32.095 | Yes |
| rs798497 | 7 | 2795957 | G/A | -0.050050 | 0.008864 | -0.022422 | 0.017634 | -0.003661 | 0.016585 | -0.006629 | 0.010695 | 0.034364 | 0.021721 | -0.016247 | 0.020347 | 31.882 | Yes |
| rs520161 | 7 | 28210660 | C/T | -0.051040 | 0.009084 | 0.008804 | 0.018014 | -0.009387 | 0.016961 | 0.002819 | 0.010891 | -0.040128 | 0.022202 | 0.027046 | 0.020788 | 31.569 | Yes |
| rs42041 | 7 | 92246744 | G/C | 0.068559 | 0.009616 | -0.010878 | 0.018930 | 0.004470 | 0.017741 | -0.010537 | 0.011548 | -0.004877 | 0.023271 | -0.013430 | 0.021735 | 50.832 | Yes |
| rs12056672 | 8 | 57177012 | A/G | 0.055769 | 0.010036 | -0.027666 | 0.019981 | 0.011443 | 0.018384 | -0.036064 | 0.012195 | 0.034955 | 0.024725 | 0.027208 | 0.022639 | 30.879 | Yes |
| rs17212354 | 8 | 74097990 | C/T | -0.056936 | 0.012416 | 0.048250 | 0.024248 | 0.056857 | 0.022805 | 0.006038 | 0.015004 | 0.016260 | 0.029998 | -0.028369 | 0.028084 | 21.029 | No |
| rs6470764 | 8 | 130725665 | T/C | -0.053513 | 0.010193 | 0.007093 | 0.020210 | 0.000017 | 0.018917 | -0.004942 | 0.012252 | 0.018757 | 0.024878 | -0.006451 | 0.023241 | 27.562 | No |
| rs733254 | 8 | 135638632 | A/C | -0.046067 | 0.009118 | 0.014804 | 0.018248 | 0.024046 | 0.017110 | 0.007181 | 0.010962 | 0.020203 | 0.022416 | -0.018136 | 0.020961 | 25.526 | No |
| rs11144688 | 9 | 78542286 | A/G | -0.064769 | 0.012761 | 0.015153 | 0.024969 | 0.008357 | 0.023520 | -0.003138 | 0.015285 | 0.026819 | 0.030686 | 0.000884 | 0.028812 | 25.761 | No |
| rs2274692 | 9 | 98224360 | G/C | 0.050500 | 0.008903 | 0.012802 | 0.017848 | -0.029045 | 0.016300 | 0.000588 | 0.010878 | -0.002730 | 0.022094 | -0.004470 | 0.020080 | 32.174 | Yes |
| rs7856267 | 9 | 99131139 | C/T | 0.059198 | 0.010707 | -0.025504 | 0.020968 | 0.000653 | 0.019514 | -0.019061 | 0.012979 | 0.032155 | 0.026022 | 0.001437 | 0.024022 | 30.569 | Yes |
| rs12156470 | 9 | 119150166 | G/T | 0.048958 | 0.010494 | -0.072819 | 0.020528 | -0.007287 | 0.019177 | 0.012083 | 0.012785 | -0.024366 | 0.025501 | 0.002338 | 0.023619 | 21.765 | No |
| rs7466269 | 9 | 133464084 | G/A | -0.043940 | 0.008575 | -0.008515 | 0.017133 | 0.030863 | 0.016120 | 0.008057 | 0.010319 | -0.028267 | 0.021121 | 0.025701 | 0.019777 | 26.257 | No |
| rs7092536 | 10 | 81131332 | C/A | -0.043210 | 0.008685 | 0.026210 | 0.017191 | -0.004988 | 0.015697 | -0.011172 | 0.010565 | 0.023348 | 0.021228 | -0.004126 | 0.019277 | 24.753 | No |
| rs10883103 | 10 | 100220280 | G/A | -0.043356 | 0.008957 | 0.053694 | 0.017822 | 0.017831 | 0.016555 | 0.011128 | 0.010923 | -0.019496 | 0.022082 | 0.000290 | 0.020353 | 23.430 | No |
| rs7952436 | 11 | 67024534 | T/C | -0.136669 | 0.014889 | 0.015404 | 0.029136 | 0.036298 | 0.027368 | -0.016646 | 0.017925 | 0.056056 | 0.035972 | -0.009484 | 0.033626 | 84.258 | Yes |
| rs11049681 | 12 | 28661655 | G/A | -0.054792 | 0.008822 | 0.050591 | 0.017538 | -0.024439 | 0.016504 | 0.006221 | 0.010594 | -0.003203 | 0.021600 | -0.007912 | 0.020239 | 38.574 | Yes |
| rs7959830 | 12 | 66347368 | T/G | -0.065009 | 0.008671 | 0.012622 | 0.017417 | -0.001016 | 0.016030 | 0.014060 | 0.010587 | 0.003783 | 0.021559 | -0.005205 | 0.019702 | 56.209 | Yes |
| rs10748128 | 12 | 69827658 | T/G | 0.040045 | 0.008696 | 0.004144 | 0.017185 | -0.010979 | 0.016188 | 0.016919 | 0.010454 | -0.035353 | 0.021170 | 0.007047 | 0.019870 | 21.206 | No |

**Table S459:** Height $\rightarrow$ Systolic blood pressure (74 SNPs, 30 at the stricter selection threshold) (continued)

| | | | | Exposure | | | | | | Outcome | | | | | | | |
|---|---|---|---|---|---|---|---|---|---|---|---|---|---|---|---|---|---|
| SNP | Chr | Position (bp) | EA/OA | $\hat{\gamma}_o$ | SE | $\hat{\gamma}_f$ | SE | $\hat{\gamma}_m$ | SE | $\hat{\beta}_o$ | SE | $\hat{\beta}_f$ | SE | $\hat{\beta}_m$ | SE | $F$ | Strict |
| rs2072593 | 12 | 93970026 | C/T | 0.056006 | 0.010114 | 0.004051 | 0.020202 | -0.018777 | 0.018881 | 0.008653 | 0.012168 | 0.006799 | 0.024846 | -0.027332 | 0.023127 | 30.664 | Yes |
| rs12829636 | 12 | 94639322 | G/A | 0.085904 | 0.018137 | -0.078389 | 0.035423 | -0.083420 | 0.033679 | -0.040854 | 0.021890 | 0.063702 | 0.043567 | 0.013546 | 0.041115 | 22.433 | No |
| rs10778161 | 12 | 102367384 | G/A | 0.045063 | 0.009394 | -0.016912 | 0.018761 | -0.019555 | 0.017279 | -0.005357 | 0.011459 | -0.020079 | 0.023377 | 0.026411 | 0.021383 | 23.011 | No |
| rs4942901 | 13 | 50548415 | T/C | 0.055032 | 0.009617 | -0.027043 | 0.019577 | 0.003686 | 0.017854 | 0.016994 | 0.011732 | -0.020528 | 0.024284 | -0.024629 | 0.022049 | 32.745 | Yes |
| rs2295164 | 14 | 92450384 | T/C | -0.047776 | 0.008496 | 0.041482 | 0.016798 | -0.001718 | 0.015497 | 0.015360 | 0.010404 | -0.013411 | 0.020911 | -0.016890 | 0.019120 | 31.622 | Yes |
| rs12592845 | 15 | 48684958 | T/C | -0.067784 | 0.014536 | 0.022943 | 0.028821 | 0.039249 | 0.026937 | -0.022095 | 0.017462 | 0.043293 | 0.035381 | 0.002580 | 0.032888 | 21.745 | No |
| rs35874463 | 15 | 67457698 | G/A | 0.080600 | 0.017213 | 0.001369 | 0.035040 | 0.012272 | 0.033075 | -0.004688 | 0.020670 | -0.001723 | 0.042905 | -0.012023 | 0.040320 | 21.926 | No |
| rs5742915 | 15 | 74336633 | C/T | 0.039501 | 0.008262 | -0.007920 | 0.016312 | -0.002092 | 0.015112 | -0.007656 | 0.009962 | -0.007736 | 0.020080 | 0.009630 | 0.018550 | 22.858 | No |
| rs4842838 | 15 | 84582124 | T/G | 0.056720 | 0.008263 | 0.015479 | 0.016357 | -0.026576 | 0.015346 | -0.000428 | 0.009944 | -0.002447 | 0.020183 | 0.011770 | 0.018881 | 47.119 | Yes |
| rs1516796 | 15 | 89353798 | A/C | 0.039288 | 0.008578 | -0.001272 | 0.016858 | -0.009328 | 0.015517 | -0.001423 | 0.010472 | 0.014592 | 0.020924 | -0.019582 | 0.019131 | 20.977 | No |
| rs28407189 | 15 | 89400680 | G/A | -0.138346 | 0.023735 | 0.047370 | 0.048157 | -0.080222 | 0.045666 | 0.049816 | 0.028692 | -0.076415 | 0.059505 | -0.049326 | 0.055955 | 33.975 | Yes |
| rs12148547 | 15 | 89446301 | A/G | -0.047538 | 0.009420 | 0.054422 | 0.018609 | -0.003463 | 0.017088 | 0.007169 | 0.011453 | 0.012492 | 0.023100 | -0.030487 | 0.021113 | 25.467 | No |
| rs2871865 | 15 | 99194896 | G/C | -0.075896 | 0.012901 | 0.012448 | 0.025747 | 0.012762 | 0.023822 | 0.002122 | 0.015518 | 0.001126 | 0.031496 | 0.011669 | 0.029098 | 34.609 | Yes |
| rs72755233 | 15 | 100692953 | A/G | -0.067792 | 0.012990 | 0.013854 | 0.025788 | -0.057035 | 0.024164 | 0.008331 | 0.015627 | -0.012129 | 0.031820 | -0.003119 | 0.029740 | 27.236 | No |
| rs78008686 | 16 | 71455088 | T/C | 0.096667 | 0.019265 | -0.143425 | 0.037455 | -0.004307 | 0.035298 | -0.013773 | 0.023193 | 0.009681 | 0.046151 | -0.012048 | 0.043358 | 25.178 | No |
| rs542939 | 17 | 27889986 | C/T | 0.046985 | 0.008690 | -0.024395 | 0.017121 | -0.006971 | 0.015956 | 0.008069 | 0.010447 | -0.013380 | 0.021150 | -0.000958 | 0.019612 | 29.233 | No |
| rs7405472 | 17 | 43222942 | C/G | -0.044347 | 0.009106 | 0.002892 | 0.018116 | 0.025140 | 0.016732 | 0.018465 | 0.011105 | 0.024918 | 0.022441 | -0.016632 | 0.020591 | 23.718 | No |
| rs9905385 | 17 | 59498250 | G/A | -0.063253 | 0.009021 | 0.017280 | 0.017817 | 0.008655 | 0.016324 | 0.024187 | 0.011011 | -0.012214 | 0.022092 | -0.004794 | 0.020103 | 49.165 | Yes |
| rs2854201 | 17 | 61947754 | A/G | 0.053546 | 0.009413 | -0.002523 | 0.018641 | -0.004038 | 0.017185 | -0.009874 | 0.011439 | 0.001304 | 0.022994 | 0.002314 | 0.021032 | 32.359 | Yes |
| rs35699973 | 18 | 20726731 | A/G | 0.059643 | 0.010361 | -0.014914 | 0.020965 | 0.038472 | 0.019123 | 0.008763 | 0.012550 | -0.016766 | 0.025783 | -0.001680 | 0.023469 | 33.137 | Yes |
| rs6054427 | 20 | 6635266 | A/G | -0.047730 | 0.008766 | 0.028634 | 0.017591 | -0.028130 | 0.016171 | 0.016507 | 0.010710 | -0.013402 | 0.021814 | -0.013670 | 0.019898 | 29.647 | No |
| rs143384 | 20 | 34025756 | G/A | 0.068549 | 0.008393 | 0.024968 | 0.016895 | 0.015584 | 0.015716 | 0.003097 | 0.010089 | -0.004616 | 0.020814 | 0.014367 | 0.019351 | 66.706 | Yes |
| rs3827339 | 22 | 33113688 | C/A | -0.052710 | 0.011359 | 0.030721 | 0.022258 | 0.022464 | 0.020529 | 0.027693 | 0.013807 | -0.023709 | 0.027544 | -0.030853 | 0.025277 | 21.533 | No |
| rs112004665 | 22 | 43637078 | T/C | -0.068016 | 0.013478 | 0.052076 | 0.026973 | 0.074933 | 0.024873 | -0.001053 | 0.016368 | 0.012139 | 0.033250 | -0.015393 | 0.030588 | 25.467 | No |

### Hourly income

**Table S460:** Hourly income → Age at first birth (6 SNPs, 0 at the stricter selection threshold)

| | | | | Exposure | | | | | | Outcome | | | | | | | |
|---|---|---|---|---|---|---|---|---|---|---|---|---|---|---|---|---|---|
| SNP | Chr | Position (bp) | EA/OA | $\hat{\gamma}_o$ | SE | $\hat{\gamma}_f$ | SE | $\hat{\gamma}_m$ | SE | $\hat{\beta}_o$ | SE | $\hat{\beta}_f$ | SE | $\hat{\beta}_m$ | SE | $F$ | Strict |
| rs74082072 | 1 | 65970925 | C/T | 0.106908 | 0.022347 | -0.142039 | 0.041408 | -0.082673 | 0.037784 | -0.029401 | 0.028616 | 0.074041 | 0.059070 | -0.030297 | 0.054933 | 22.887 | No |
| rs2363767 | 1 | 202929639 | T/C | -0.076627 | 0.015412 | 0.036794 | 0.028513 | 0.094150 | 0.025672 | -0.007012 | 0.019956 | -0.013399 | 0.040781 | 0.029673 | 0.037355 | 24.720 | No |
| rs13432574 | 2 | 43544328 | G/A | -0.072611 | 0.015272 | 0.059057 | 0.028316 | 0.084425 | 0.025551 | 0.025405 | 0.019604 | -0.025589 | 0.040988 | -0.022910 | 0.037699 | 22.605 | No |
| rs876569 | 2 | 239032507 | C/T | 0.059003 | 0.012713 | -0.061234 | 0.023354 | -0.058681 | 0.020839 | 0.022078 | 0.016238 | -0.018938 | 0.033226 | -0.024029 | 0.030140 | 21.540 | No |
| rs1388500 | 3 | 68388365 | G/C | 0.059040 | 0.012800 | -0.037016 | 0.023612 | -0.069561 | 0.021153 | -0.006407 | 0.016364 | -0.005269 | 0.034679 | 0.014722 | 0.031269 | 21.275 | No |
| rs10114227 | 9 | 78215586 | C/T | 0.058025 | 0.012168 | -0.032823 | 0.022418 | -0.074638 | 0.020661 | -0.002609 | 0.015469 | 0.005633 | 0.032370 | 0.006163 | 0.030070 | 22.740 | No |

**Table S461:** Hourly income → Age at menarche (6 SNPs, 0 at the stricter selection threshold)

| | | | | Exposure | | | | | | Outcome | | | | | | | |
|---|---|---|---|---|---|---|---|---|---|---|---|---|---|---|---|---|---|
| SNP | Chr | Position (bp) | EA/OA | $\hat{\gamma}_o$ | SE | $\hat{\gamma}_f$ | SE | $\hat{\gamma}_m$ | SE | $\hat{\beta}_o$ | SE | $\hat{\beta}_f$ | SE | $\hat{\beta}_m$ | SE | $F$ | Strict |
| rs74082072 | 1 | 65970925 | C/T | 0.106908 | 0.022347 | -0.142039 | 0.041408 | -0.082673 | 0.037784 | 0.001525 | 0.024718 | -0.056888 | 0.048853 | 0.064017 | 0.045028 | 22.887 | No |
| rs2363767 | 1 | 202929639 | T/C | -0.076627 | 0.015412 | 0.036794 | 0.028513 | 0.094150 | 0.025672 | 0.040711 | 0.017071 | -0.043884 | 0.033704 | -0.024944 | 0.030390 | 24.720 | No |
| rs13432574 | 2 | 43544328 | G/A | -0.072611 | 0.015272 | 0.059057 | 0.028316 | 0.084425 | 0.025551 | 0.022617 | 0.016724 | 0.011471 | 0.033405 | -0.028895 | 0.030293 | 22.605 | No |
| rs876569 | 2 | 239032507 | C/T | 0.059003 | 0.012713 | -0.061234 | 0.023354 | -0.058681 | 0.020839 | 0.016470 | 0.013940 | -0.021761 | 0.027409 | -0.015031 | 0.024620 | 21.540 | No |
| rs1388500 | 3 | 68388365 | G/C | 0.059040 | 0.012800 | -0.037016 | 0.023612 | -0.069561 | 0.021153 | -0.000150 | 0.013996 | -0.005426 | 0.027886 | 0.009971 | 0.025196 | 21.275 | No |
| rs10114227 | 9 | 78215586 | C/T | 0.058025 | 0.012168 | -0.032823 | 0.022418 | -0.074638 | 0.020661 | -0.000884 | 0.013322 | 0.016242 | 0.026360 | -0.015961 | 0.024376 | 22.740 | No |

**Table S462:** Hourly income → Asthma (6 SNPs, 0 at the stricter selection threshold)

| | | | | Exposure | | | | | | Outcome | | | | | | | |
|---|---|---|---|---|---|---|---|---|---|---|---|---|---|---|---|---|---|
| SNP | Chr | Position (bp) | EA/OA | $\hat{\gamma}_o$ | SE | $\hat{\gamma}_f$ | SE | $\hat{\gamma}_m$ | SE | $\hat{\beta}_o$ | SE | $\hat{\beta}_f$ | SE | $\hat{\beta}_m$ | SE | $F$ | Strict |
| rs74082072 | 1 | 65970925 | C/T | 0.106908 | 0.022347 | -0.142039 | 0.041408 | -0.082673 | 0.037784 | -0.007528 | 0.006962 | 0.015217 | 0.013930 | -0.000922 | 0.012877 | 22.887 | No |
| rs2363767 | 1 | 202929639 | T/C | -0.076627 | 0.015412 | 0.036794 | 0.028513 | 0.094150 | 0.025672 | -0.008437 | 0.004804 | 0.002883 | 0.009560 | 0.015650 | 0.008736 | 24.720 | No |
| rs13432574 | 2 | 43544328 | G/A | -0.072611 | 0.015272 | 0.059057 | 0.028316 | 0.084425 | 0.025551 | 0.010786 | 0.004756 | -0.000250 | 0.009511 | -0.018980 | 0.008689 | 22.605 | No |
| rs876569 | 2 | 239032507 | C/T | 0.059003 | 0.012713 | -0.061234 | 0.023354 | -0.058681 | 0.020839 | 0.009176 | 0.003939 | -0.006996 | 0.007817 | -0.008265 | 0.007088 | 21.540 | No |
| rs1388500 | 3 | 68388365 | G/C | 0.059040 | 0.012800 | -0.037016 | 0.023612 | -0.069561 | 0.021153 | -0.000740 | 0.003985 | 0.008168 | 0.007935 | -0.003183 | 0.007202 | 21.275 | No |
| rs10114227 | 9 | 78215586 | C/T | 0.058025 | 0.012168 | -0.032823 | 0.022418 | -0.074638 | 0.020661 | -0.002176 | 0.003759 | 0.003495 | 0.007504 | 0.002197 | 0.007004 | 22.740 | No |

**Table S463:** Hourly income $\rightarrow$ BMI (6 SNPs, 0 at the stricter selection threshold)

| | | | | Exposure | | | | | | Outcome | | | | | | | |
|---|---|---|---|---|---|---|---|---|---|---|---|---|---|---|---|---|---|
| SNP | Chr | Position (bp) | EA/OA | $\hat{\gamma}_o$ | SE | $\hat{\gamma}_f$ | SE | $\hat{\gamma}_m$ | SE | $\hat{\beta}_o$ | SE | $\hat{\beta}_f$ | SE | $\hat{\beta}_m$ | SE | $F$ | Strict |
| rs74082072 | 1 | 65970925 | C/T | 0.106908 | 0.022347 | -0.142039 | 0.041408 | -0.082673 | 0.037784 | 0.006403 | 0.018072 | 0.056951 | 0.036419 | -0.030143 | 0.033657 | 22.887 | No |
| rs2363767 | 1 | 202929639 | T/C | -0.076627 | 0.015412 | 0.036794 | 0.028513 | 0.094150 | 0.025672 | -0.022513 | 0.012396 | 0.061232 | 0.024922 | -0.009701 | 0.022809 | 24.720 | No |
| rs13432574 | 2 | 43544328 | G/A | -0.072611 | 0.015272 | 0.059057 | 0.028316 | 0.084425 | 0.025551 | 0.005519 | 0.012297 | -0.016040 | 0.024787 | 0.001372 | 0.022718 | 22.605 | No |
| rs876569 | 2 | 239032507 | C/T | 0.059003 | 0.012713 | -0.061234 | 0.023354 | -0.058681 | 0.020839 | 0.003028 | 0.010125 | -0.014376 | 0.020320 | 0.004487 | 0.018502 | 21.540 | No |
| rs1388500 | 3 | 68388365 | G/C | 0.059040 | 0.012800 | -0.037016 | 0.023612 | -0.069561 | 0.021153 | -0.006473 | 0.010256 | 0.012838 | 0.020650 | 0.003384 | 0.018815 | 21.275 | No |
| rs10114227 | 9 | 78215586 | C/T | 0.058025 | 0.012168 | -0.032823 | 0.022418 | -0.074638 | 0.020661 | -0.008611 | 0.009775 | 0.004319 | 0.019614 | 0.014891 | 0.018330 | 22.740 | No |

**Table S464:** Hourly income $\rightarrow$ Cigarettes per day (6 SNPs, 0 at the stricter selection threshold)

| | | | | Exposure | | | | | | Outcome | | | | | | | |
|---|---|---|---|---|---|---|---|---|---|---|---|---|---|---|---|---|---|
| SNP | Chr | Position (bp) | EA/OA | $\hat{\gamma}_o$ | SE | $\hat{\gamma}_f$ | SE | $\hat{\gamma}_m$ | SE | $\hat{\beta}_o$ | SE | $\hat{\beta}_f$ | SE | $\hat{\beta}_m$ | SE | $F$ | Strict |
| rs74082072 | 1 | 65970925 | C/T | 0.106908 | 0.022347 | -0.142039 | 0.041408 | -0.082673 | 0.037784 | -0.025915 | 0.033472 | -0.021113 | 0.070647 | 0.075948 | 0.065707 | 22.887 | No |
| rs2363767 | 1 | 202929639 | T/C | -0.076627 | 0.015412 | 0.036794 | 0.028513 | 0.094150 | 0.025672 | 0.000599 | 0.023323 | 0.000196 | 0.048537 | -0.000683 | 0.044624 | 24.720 | No |
| rs13432574 | 2 | 43544328 | G/A | -0.072611 | 0.015272 | 0.059057 | 0.028316 | 0.084425 | 0.025551 | 0.010236 | 0.022921 | -0.044847 | 0.049552 | 0.011712 | 0.045702 | 22.605 | No |
| rs876569 | 2 | 239032507 | C/T | 0.059003 | 0.012713 | -0.061234 | 0.023354 | -0.058681 | 0.020839 | 0.001009 | 0.018929 | -0.044922 | 0.039812 | 0.033114 | 0.036171 | 21.540 | No |
| rs1388500 | 3 | 68388365 | G/C | 0.059040 | 0.012800 | -0.037016 | 0.023612 | -0.069561 | 0.021153 | -0.001048 | 0.019050 | -0.011497 | 0.041267 | 0.010766 | 0.037993 | 21.275 | No |
| rs10114227 | 9 | 78215586 | C/T | 0.058025 | 0.012168 | -0.032823 | 0.022418 | -0.074638 | 0.020661 | 0.009826 | 0.018251 | -0.029008 | 0.038878 | 0.009096 | 0.036389 | 22.740 | No |

**Table S465:** Hourly income $\rightarrow$ Cognitive performance (6 SNPs, 0 at the stricter selection threshold)

| | | | | Exposure | | | | | | Outcome | | | | | | | |
|---|---|---|---|---|---|---|---|---|---|---|---|---|---|---|---|---|---|
| SNP | Chr | Position (bp) | EA/OA | $\hat{\gamma}_o$ | SE | $\hat{\gamma}_f$ | SE | $\hat{\gamma}_m$ | SE | $\hat{\beta}_o$ | SE | $\hat{\beta}_f$ | SE | $\hat{\beta}_m$ | SE | $F$ | Strict |
| rs74082072 | 1 | 65970925 | C/T | 0.106908 | 0.022347 | -0.142039 | 0.041408 | -0.082673 | 0.037784 | 0.014856 | 0.029282 | -0.038431 | 0.057313 | 0.008784 | 0.052425 | 22.887 | No |
| rs2363767 | 1 | 202929639 | T/C | -0.076627 | 0.015412 | 0.036794 | 0.028513 | 0.094150 | 0.025672 | -0.017284 | 0.019933 | 0.012522 | 0.038858 | 0.015387 | 0.035895 | 24.720 | No |
| rs13432574 | 2 | 43544328 | G/A | -0.072611 | 0.015272 | 0.059057 | 0.028316 | 0.084425 | 0.025551 | -0.032596 | 0.019659 | -0.008899 | 0.038647 | 0.064984 | 0.035889 | 22.605 | No |
| rs876569 | 2 | 239032507 | C/T | 0.059003 | 0.012713 | -0.061234 | 0.023354 | -0.058681 | 0.020839 | 0.016197 | 0.016513 | 0.049762 | 0.032346 | -0.094111 | 0.029793 | 21.540 | No |
| rs1388500 | 3 | 68388365 | G/C | 0.059040 | 0.012800 | -0.037016 | 0.023612 | -0.069561 | 0.021153 | -0.017168 | 0.016621 | -0.003838 | 0.032782 | 0.045330 | 0.030214 | 21.275 | No |
| rs10114227 | 9 | 78215586 | C/T | 0.058025 | 0.012168 | -0.032823 | 0.022418 | -0.074638 | 0.020661 | 0.038169 | 0.015897 | -0.037664 | 0.031342 | -0.039000 | 0.029222 | 22.740 | No |

**Table S466:** Hourly income $\rightarrow$ Depressive symptoms (6 SNPs, 0 at the stricter selection threshold)

| | | | | Exposure | | | | | | Outcome | | | | | | | |
|---|---|---|---|---|---|---|---|---|---|---|---|---|---|---|---|---|---|
| SNP | Chr | Position (bp) | EA/OA | $\hat{\gamma}_o$ | SE | $\hat{\gamma}_f$ | SE | $\hat{\gamma}_m$ | SE | $\hat{\beta}_o$ | SE | $\hat{\beta}_f$ | SE | $\hat{\beta}_m$ | SE | $F$ | Strict |
| rs74082072 | 1 | 65970925 | C/T | 0.106908 | 0.022347 | -0.142039 | 0.041408 | -0.082673 | 0.037784 | 0.024139 | 0.019360 | -0.040056 | 0.038822 | -0.006729 | 0.035988 | 22.887 | No |
| rs2363767 | 1 | 202929639 | T/C | -0.076627 | 0.015412 | 0.036794 | 0.028513 | 0.094150 | 0.025672 | 0.011524 | 0.013364 | 0.011821 | 0.026515 | -0.032950 | 0.024193 | 24.720 | No |
| rs13432574 | 2 | 43544328 | G/A | -0.072611 | 0.015272 | 0.059057 | 0.028316 | 0.084425 | 0.025551 | 0.022704 | 0.013237 | 0.005282 | 0.026345 | -0.042135 | 0.024033 | 22.605 | No |
| rs876569 | 2 | 239032507 | C/T | 0.059003 | 0.012713 | -0.061234 | 0.023354 | -0.058681 | 0.020839 | -0.003391 | 0.010951 | -0.022234 | 0.021700 | 0.032484 | 0.019691 | 21.540 | No |
| rs1388500 | 3 | 68388365 | G/C | 0.059040 | 0.012800 | -0.037016 | 0.023612 | -0.069561 | 0.021153 | -0.015904 | 0.011093 | -0.001322 | 0.022084 | 0.028753 | 0.020067 | 21.275 | No |
| rs10114227 | 9 | 78215586 | C/T | 0.058025 | 0.012168 | -0.032823 | 0.022418 | -0.074638 | 0.020661 | 0.018075 | 0.010441 | -0.033292 | 0.020842 | -0.004155 | 0.019491 | 22.740 | No |

**Table S467:** Hourly income $\rightarrow$ Diastolic blood pressure (6 SNPs, 0 at the stricter selection threshold)

| | | | | Exposure | | | | | | Outcome | | | | | | | |
|---|---|---|---|---|---|---|---|---|---|---|---|---|---|---|---|---|---|
| SNP | Chr | Position (bp) | EA/OA | $\hat{\gamma}_o$ | SE | $\hat{\gamma}_f$ | SE | $\hat{\gamma}_m$ | SE | $\hat{\beta}_o$ | SE | $\hat{\beta}_f$ | SE | $\hat{\beta}_m$ | SE | $F$ | Strict |
| rs74082072 | 1 | 65970925 | C/T | 0.106908 | 0.022347 | -0.142039 | 0.041408 | -0.082673 | 0.037784 | 0.016961 | 0.018649 | -0.041578 | 0.037645 | 0.027892 | 0.034882 | 22.887 | No |
| rs2363767 | 1 | 202929639 | T/C | -0.076627 | 0.015412 | 0.036794 | 0.028513 | 0.094150 | 0.025672 | -0.015179 | 0.012838 | 0.043319 | 0.025877 | -0.000375 | 0.023684 | 24.720 | No |
| rs13432574 | 2 | 43544328 | G/A | -0.072611 | 0.015272 | 0.059057 | 0.028316 | 0.084425 | 0.025551 | 0.017497 | 0.012723 | -0.064162 | 0.025785 | 0.024104 | 0.023593 | 22.605 | No |
| rs876569 | 2 | 239032507 | C/T | 0.059003 | 0.012713 | -0.061234 | 0.023354 | -0.058681 | 0.020839 | -0.012321 | 0.010497 | 0.009278 | 0.021136 | 0.024778 | 0.019224 | 21.540 | No |
| rs1388500 | 3 | 68388365 | G/C | 0.059040 | 0.012800 | -0.037016 | 0.023612 | -0.069561 | 0.021153 | 0.003800 | 0.010631 | -0.030953 | 0.021459 | 0.024944 | 0.019550 | 21.275 | No |
| rs10114227 | 9 | 78215586 | C/T | 0.058025 | 0.012168 | -0.032823 | 0.022418 | -0.074638 | 0.020661 | -0.015650 | 0.010085 | 0.001192 | 0.020334 | 0.024625 | 0.019009 | 22.740 | No |

**Table S468:** Hourly income $\rightarrow$ Drinks per week (6 SNPs, 0 at the stricter selection threshold)

| | | | | Exposure | | | | | | Outcome | | | | | | | |
|---|---|---|---|---|---|---|---|---|---|---|---|---|---|---|---|---|---|
| SNP | Chr | Position (bp) | EA/OA | $\hat{\gamma}_o$ | SE | $\hat{\gamma}_f$ | SE | $\hat{\gamma}_m$ | SE | $\hat{\beta}_o$ | SE | $\hat{\beta}_f$ | SE | $\hat{\beta}_m$ | SE | $F$ | Strict |
| rs74082072 | 1 | 65970925 | C/T | 0.106908 | 0.022347 | -0.142039 | 0.041408 | -0.082673 | 0.037784 | 0.031012 | 0.033120 | 0.037341 | 0.067482 | -0.093805 | 0.062790 | 22.887 | No |
| rs2363767 | 1 | 202929639 | T/C | -0.076627 | 0.015412 | 0.036794 | 0.028513 | 0.094150 | 0.025672 | -0.027149 | 0.022648 | 0.049386 | 0.044709 | 0.001414 | 0.040427 | 24.720 | No |
| rs13432574 | 2 | 43544328 | G/A | -0.072611 | 0.015272 | 0.059057 | 0.028316 | 0.084425 | 0.025551 | -0.005926 | 0.022205 | -0.029479 | 0.044826 | 0.032123 | 0.040798 | 22.605 | No |
| rs876569 | 2 | 239032507 | C/T | 0.059003 | 0.012713 | -0.061234 | 0.023354 | -0.058681 | 0.020839 | -0.018238 | 0.018707 | 0.024172 | 0.037310 | 0.014236 | 0.034059 | 21.540 | No |
| rs1388500 | 3 | 68388365 | G/C | 0.059040 | 0.012800 | -0.037016 | 0.023612 | -0.069561 | 0.021153 | -0.024020 | 0.018841 | 0.040460 | 0.037098 | 0.018481 | 0.033652 | 21.275 | No |
| rs10114227 | 9 | 78215586 | C/T | 0.058025 | 0.012168 | -0.032823 | 0.022418 | -0.074638 | 0.020661 | 0.012550 | 0.017706 | 0.025858 | 0.035653 | -0.044912 | 0.033389 | 22.740 | No |

**Table S469:** Hourly income $\rightarrow$ Eczema (6 SNPs, 0 at the stricter selection threshold)

| | | | | Exposure | | | | | | Outcome | | | | | | | |
|---|---|---|---|---|---|---|---|---|---|---|---|---|---|---|---|---|---|
| SNP | Chr | Position (bp) | EA/OA | $\hat{\gamma}_o$ | SE | $\hat{\gamma}_f$ | SE | $\hat{\gamma}_m$ | SE | $\hat{\beta}_o$ | SE | $\hat{\beta}_f$ | SE | $\hat{\beta}_m$ | SE | $F$ | Strict |
| rs74082072 | 1 | 65970925 | C/T | 0.106908 | 0.022347 | -0.142039 | 0.041408 | -0.082673 | 0.037784 | 0.003599 | 0.003465 | 0.008503 | 0.006899 | -0.011587 | 0.006379 | 22.887 | No |
| rs2363767 | 1 | 202929639 | T/C | -0.076627 | 0.015412 | 0.036794 | 0.028513 | 0.094150 | 0.025672 | -0.002299 | 0.002396 | 0.009308 | 0.004733 | -0.003591 | 0.004301 | 24.720 | No |
| rs13432574 | 2 | 43544328 | G/A | -0.072611 | 0.015272 | 0.059057 | 0.028316 | 0.084425 | 0.025551 | 0.002902 | 0.002364 | -0.004694 | 0.004713 | -0.001153 | 0.004297 | 22.605 | No |
| rs876569 | 2 | 239032507 | C/T | 0.059003 | 0.012713 | -0.061234 | 0.023354 | -0.058681 | 0.020839 | 0.001186 | 0.001961 | 0.004895 | 0.003881 | -0.006609 | 0.003519 | 21.540 | No |
| rs1388500 | 3 | 68388365 | G/C | 0.059040 | 0.012800 | -0.037016 | 0.023612 | -0.069561 | 0.021153 | -0.000743 | 0.001982 | 0.004060 | 0.003949 | -0.002180 | 0.003572 | 21.275 | No |
| rs10114227 | 9 | 78215586 | C/T | 0.058025 | 0.012168 | -0.032823 | 0.022418 | -0.074638 | 0.020661 | 0.001631 | 0.001866 | -0.002047 | 0.003710 | -0.001198 | 0.003464 | 22.740 | No |

**Table S470:** Hourly income $\rightarrow$ Educational attainment (6 SNPs, 0 at the stricter selection threshold)

| | | | | Exposure | | | | | | Outcome | | | | | | | |
|---|---|---|---|---|---|---|---|---|---|---|---|---|---|---|---|---|---|
| SNP | Chr | Position (bp) | EA/OA | $\hat{\gamma}_o$ | SE | $\hat{\gamma}_f$ | SE | $\hat{\gamma}_m$ | SE | $\hat{\beta}_o$ | SE | $\hat{\beta}_f$ | SE | $\hat{\beta}_m$ | SE | $F$ | Strict |
| rs74082072 | 1 | 65970925 | C/T | 0.106908 | 0.022347 | -0.142039 | 0.041408 | -0.082673 | 0.037784 | 0.012096 | 0.017095 | 0.006314 | 0.034175 | -0.035988 | 0.031666 | 22.887 | No |
| rs2363767 | 1 | 202929639 | T/C | -0.076627 | 0.015412 | 0.036794 | 0.028513 | 0.094150 | 0.025672 | -0.016131 | 0.011725 | 0.003727 | 0.023391 | 0.017813 | 0.021437 | 24.720 | No |
| rs13432574 | 2 | 43544328 | G/A | -0.072611 | 0.015272 | 0.059057 | 0.028316 | 0.084425 | 0.025551 | -0.021218 | 0.011634 | 0.004497 | 0.023246 | 0.025327 | 0.021343 | 22.605 | No |
| rs876569 | 2 | 239032507 | C/T | 0.059003 | 0.012713 | -0.061234 | 0.023354 | -0.058681 | 0.020839 | 0.012320 | 0.009538 | 0.017486 | 0.019004 | -0.046406 | 0.017358 | 21.540 | No |
| rs1388500 | 3 | 68388365 | G/C | 0.059040 | 0.012800 | -0.037016 | 0.023612 | -0.069561 | 0.021153 | 0.003180 | 0.009685 | 0.007508 | 0.019299 | -0.008732 | 0.017645 | 21.275 | No |
| rs10114227 | 9 | 78215586 | C/T | 0.058025 | 0.012168 | -0.032823 | 0.022418 | -0.074638 | 0.020661 | 0.037189 | 0.009284 | -0.044760 | 0.018402 | -0.016386 | 0.017224 | 22.740 | No |

**Table S471:** Hourly income $\rightarrow$ Ever smoked (6 SNPs, 0 at the stricter selection threshold)

| | | | | Exposure | | | | | | Outcome | | | | | | | |
|---|---|---|---|---|---|---|---|---|---|---|---|---|---|---|---|---|---|
| SNP | Chr | Position (bp) | EA/OA | $\hat{\gamma}_o$ | SE | $\hat{\gamma}_f$ | SE | $\hat{\gamma}_m$ | SE | $\hat{\beta}_o$ | SE | $\hat{\beta}_f$ | SE | $\hat{\beta}_m$ | SE | $F$ | Strict |
| rs74082072 | 1 | 65970925 | C/T | 0.106908 | 0.022347 | -0.142039 | 0.041408 | -0.082673 | 0.037784 | -0.001020 | 0.009181 | 0.006038 | 0.018557 | 0.001656 | 0.017160 | 22.887 | No |
| rs2363767 | 1 | 202929639 | T/C | -0.076627 | 0.015412 | 0.036794 | 0.028513 | 0.094150 | 0.025672 | 0.004555 | 0.006315 | 0.008488 | 0.012715 | -0.018303 | 0.011626 | 24.720 | No |
| rs13432574 | 2 | 43544328 | G/A | -0.072611 | 0.015272 | 0.059057 | 0.028316 | 0.084425 | 0.025551 | -0.003153 | 0.006267 | 0.002596 | 0.012649 | 0.005783 | 0.011571 | 22.605 | No |
| rs876569 | 2 | 239032507 | C/T | 0.059003 | 0.012713 | -0.061234 | 0.023354 | -0.058681 | 0.020839 | -0.000046 | 0.005171 | -0.005827 | 0.010390 | 0.004216 | 0.009442 | 21.540 | No |
| rs1388500 | 3 | 68388365 | G/C | 0.059040 | 0.012800 | -0.037016 | 0.023612 | -0.069561 | 0.021153 | 0.000116 | 0.005234 | 0.004496 | 0.010559 | -0.004159 | 0.009600 | 21.275 | No |
| rs10114227 | 9 | 78215586 | C/T | 0.058025 | 0.012168 | -0.032823 | 0.022418 | -0.074638 | 0.020661 | 0.006473 | 0.004959 | 0.011478 | 0.009996 | -0.024345 | 0.009338 | 22.740 | No |

**Table S472:** Hourly income $\rightarrow$ Ever used cannabis (6 SNPs, 0 at the stricter selection threshold)

| | | | | Exposure | | | | | | Outcome | | | | | | | |
|---|---|---|---|---|---|---|---|---|---|---|---|---|---|---|---|---|---|
| SNP | Chr | Position (bp) | EA/OA | $\hat{\gamma}_o$ | SE | $\hat{\gamma}_f$ | SE | $\hat{\gamma}_m$ | SE | $\hat{\beta}_o$ | SE | $\hat{\beta}_f$ | SE | $\hat{\beta}_m$ | SE | $F$ | Strict |
| rs74082072 | 1 | 65970925 | C/T | 0.106908 | 0.022347 | -0.142039 | 0.041408 | -0.082673 | 0.037784 | -0.000054 | 0.012927 | -0.002417 | 0.026403 | 0.003296 | 0.024575 | 22.887 | No |
| rs2363767 | 1 | 202929639 | T/C | -0.076627 | 0.015412 | 0.036794 | 0.028513 | 0.094150 | 0.025672 | -0.015949 | 0.008834 | 0.051829 | 0.017508 | -0.021809 | 0.015833 | 24.720 | No |
| rs13432574 | 2 | 43544328 | G/A | -0.072611 | 0.015272 | 0.059057 | 0.028316 | 0.084425 | 0.025551 | 0.005487 | 0.008659 | -0.018205 | 0.017546 | 0.004473 | 0.015980 | 22.605 | No |
| rs876569 | 2 | 239032507 | C/T | 0.059003 | 0.012713 | -0.061234 | 0.023354 | -0.058681 | 0.020839 | 0.004618 | 0.007293 | -0.011583 | 0.014602 | 0.006372 | 0.013337 | 21.540 | No |
| rs1388500 | 3 | 68388365 | G/C | 0.059040 | 0.012800 | -0.037016 | 0.023612 | -0.069561 | 0.021153 | 0.000566 | 0.007345 | 0.006469 | 0.014535 | -0.005505 | 0.013196 | 21.275 | No |
| rs10114227 | 9 | 78215586 | C/T | 0.058025 | 0.012168 | -0.032823 | 0.022418 | -0.074638 | 0.020661 | 0.009305 | 0.006911 | 0.001270 | 0.013973 | -0.018693 | 0.013086 | 22.740 | No |

**Table S473:** Hourly income $\rightarrow$ $FEV_1$ (6 SNPs, 0 at the stricter selection threshold)

| | | | | Exposure | | | | | | Outcome | | | | | | | |
|---|---|---|---|---|---|---|---|---|---|---|---|---|---|---|---|---|---|
| SNP | Chr | Position (bp) | EA/OA | $\hat{\gamma}_o$ | SE | $\hat{\gamma}_f$ | SE | $\hat{\gamma}_m$ | SE | $\hat{\beta}_o$ | SE | $\hat{\beta}_f$ | SE | $\hat{\beta}_m$ | SE | $F$ | Strict |
| rs74082072 | 1 | 65970925 | C/T | 0.106908 | 0.022347 | -0.142039 | 0.041408 | -0.082673 | 0.037784 | -0.017687 | 0.017363 | -0.001262 | 0.034730 | -0.003116 | 0.032090 | 22.887 | No |
| rs2363767 | 1 | 202929639 | T/C | -0.076627 | 0.015412 | 0.036794 | 0.028513 | 0.094150 | 0.025672 | -0.010329 | 0.011953 | 0.008756 | 0.023800 | 0.005650 | 0.021739 | 24.720 | No |
| rs13432574 | 2 | 43544328 | G/A | -0.072611 | 0.015272 | 0.059057 | 0.028316 | 0.084425 | 0.025551 | -0.034519 | 0.011832 | 0.036358 | 0.023697 | 0.031920 | 0.021644 | 22.605 | No |
| rs876569 | 2 | 239032507 | C/T | 0.059003 | 0.012713 | -0.061234 | 0.023354 | -0.058681 | 0.020839 | -0.003300 | 0.009779 | -0.005523 | 0.019429 | 0.004562 | 0.017648 | 21.540 | No |
| rs1388500 | 3 | 68388365 | G/C | 0.059040 | 0.012800 | -0.037016 | 0.023612 | -0.069561 | 0.021153 | 0.009243 | 0.009896 | -0.001483 | 0.019703 | -0.006775 | 0.017927 | 21.275 | No |
| rs10114227 | 9 | 78215586 | C/T | 0.058025 | 0.012168 | -0.032823 | 0.022418 | -0.074638 | 0.020661 | -0.007571 | 0.009368 | -0.005460 | 0.018741 | 0.021438 | 0.017499 | 22.740 | No |

**Table S474:** Hourly income $\rightarrow$ Hay fever (6 SNPs, 0 at the stricter selection threshold)

| | | | | Exposure | | | | | | Outcome | | | | | | | |
|---|---|---|---|---|---|---|---|---|---|---|---|---|---|---|---|---|---|
| SNP | Chr | Position (bp) | EA/OA | $\hat{\gamma}_o$ | SE | $\hat{\gamma}_f$ | SE | $\hat{\gamma}_m$ | SE | $\hat{\beta}_o$ | SE | $\hat{\beta}_f$ | SE | $\hat{\beta}_m$ | SE | $F$ | Strict |
| rs74082072 | 1 | 65970925 | C/T | 0.106908 | 0.022347 | -0.142039 | 0.041408 | -0.082673 | 0.037784 | 0.004478 | 0.007550 | -0.003338 | 0.015560 | -0.009895 | 0.014266 | 22.887 | No |
| rs2363767 | 1 | 202929639 | T/C | -0.076627 | 0.015412 | 0.036794 | 0.028513 | 0.094150 | 0.025672 | -0.006056 | 0.005198 | 0.006561 | 0.010514 | 0.006496 | 0.009665 | 24.720 | No |
| rs13432574 | 2 | 43544328 | G/A | -0.072611 | 0.015272 | 0.059057 | 0.028316 | 0.084425 | 0.025551 | 0.001413 | 0.005142 | 0.005169 | 0.010475 | -0.002392 | 0.009634 | 22.605 | No |
| rs876569 | 2 | 239032507 | C/T | 0.059003 | 0.012713 | -0.061234 | 0.023354 | -0.058681 | 0.020839 | 0.003113 | 0.004261 | 0.006977 | 0.008622 | -0.013528 | 0.007885 | 21.540 | No |
| rs1388500 | 3 | 68388365 | G/C | 0.059040 | 0.012800 | -0.037016 | 0.023612 | -0.069561 | 0.021153 | 0.000632 | 0.004309 | 0.002991 | 0.008710 | -0.002546 | 0.007957 | 21.275 | No |
| rs10114227 | 9 | 78215586 | C/T | 0.058025 | 0.012168 | -0.032823 | 0.022418 | -0.074638 | 0.020661 | 0.003168 | 0.004068 | 0.001567 | 0.008288 | -0.009249 | 0.007769 | 22.740 | No |

**Table S475:** Hourly income → HDL cholesterol (6 SNPs, 0 at the stricter selection threshold)

| | | | | Exposure | | | | | | Outcome | | | | | | | |
|---|---|---|---|---|---|---|---|---|---|---|---|---|---|---|---|---|---|
| SNP | Chr | Position (bp) | EA/OA | $\hat{\gamma}_o$ | SE | $\hat{\gamma}_f$ | SE | $\hat{\gamma}_m$ | SE | $\hat{\beta}_o$ | SE | $\hat{\beta}_f$ | SE | $\hat{\beta}_m$ | SE | $F$ | Strict |
| rs74082072 | 1 | 65970925 | C/T | 0.106908 | 0.022347 | -0.142039 | 0.041408 | -0.082673 | 0.037784 | -0.030366 | 0.019689 | 0.009365 | 0.039831 | 0.005677 | 0.036604 | 22.887 | No |
| rs2363767 | 1 | 202929639 | T/C | -0.076627 | 0.015412 | 0.036794 | 0.028513 | 0.094150 | 0.025672 | 0.020171 | 0.013467 | -0.021188 | 0.027046 | -0.015310 | 0.024839 | 24.720 | No |
| rs13432574 | 2 | 43544328 | G/A | -0.072611 | 0.015272 | 0.059057 | 0.028316 | 0.084425 | 0.025551 | -0.024811 | 0.013373 | 0.020599 | 0.027123 | 0.024736 | 0.024868 | 22.605 | No |
| rs876569 | 2 | 239032507 | C/T | 0.059003 | 0.012713 | -0.061234 | 0.023354 | -0.058681 | 0.020839 | -0.003101 | 0.010993 | 0.010155 | 0.022063 | -0.012076 | 0.020087 | 21.540 | No |
| rs1388500 | 3 | 68388365 | G/C | 0.059040 | 0.012800 | -0.037016 | 0.023612 | -0.069561 | 0.021153 | -0.012056 | 0.011131 | 0.013138 | 0.022290 | 0.014866 | 0.020364 | 21.275 | No |
| rs10114227 | 9 | 78215586 | C/T | 0.058025 | 0.012168 | -0.032823 | 0.022418 | -0.074638 | 0.020661 | -0.009995 | 0.010591 | -0.001604 | 0.021217 | 0.013170 | 0.019839 | 22.740 | No |

**Table S476:** Hourly income → Height (6 SNPs, 0 at the stricter selection threshold)

| | | | | Exposure | | | | | | Outcome | | | | | | | |
|---|---|---|---|---|---|---|---|---|---|---|---|---|---|---|---|---|---|
| SNP | Chr | Position (bp) | EA/OA | $\hat{\gamma}_o$ | SE | $\hat{\gamma}_f$ | SE | $\hat{\gamma}_m$ | SE | $\hat{\beta}_o$ | SE | $\hat{\beta}_f$ | SE | $\hat{\beta}_m$ | SE | $F$ | Strict |
| rs74082072 | 1 | 65970925 | C/T | 0.106908 | 0.022347 | -0.142039 | 0.041408 | -0.082673 | 0.037784 | -0.014615 | 0.015442 | 0.033359 | 0.030637 | -0.002787 | 0.028388 | 22.887 | No |
| rs2363767 | 1 | 202929639 | T/C | -0.076627 | 0.015412 | 0.036794 | 0.028513 | 0.094150 | 0.025672 | -0.013375 | 0.010565 | -0.010921 | 0.020877 | 0.049857 | 0.019178 | 24.720 | No |
| rs13432574 | 2 | 43544328 | G/A | -0.072611 | 0.015272 | 0.059057 | 0.028316 | 0.084425 | 0.025551 | -0.000817 | 0.010497 | 0.016534 | 0.020728 | 0.000791 | 0.019098 | 22.605 | No |
| rs876569 | 2 | 239032507 | C/T | 0.059003 | 0.012713 | -0.061234 | 0.023354 | -0.058681 | 0.020839 | -0.012036 | 0.008571 | 0.005899 | 0.016924 | 0.007140 | 0.015531 | 21.540 | No |
| rs1388500 | 3 | 68388365 | G/C | 0.059040 | 0.012800 | -0.037016 | 0.023612 | -0.069561 | 0.021153 | -0.013498 | 0.008709 | 0.013567 | 0.017204 | 0.012225 | 0.015806 | 21.275 | No |
| rs10114227 | 9 | 78215586 | C/T | 0.058025 | 0.012168 | -0.032823 | 0.022418 | -0.074638 | 0.020661 | 0.006934 | 0.008410 | 0.025929 | 0.016465 | -0.031951 | 0.015446 | 22.740 | No |

**Table S477:** Hourly income → Household income (6 SNPs, 0 at the stricter selection threshold)

| | | | | Exposure | | | | | | Outcome | | | | | | | |
|---|---|---|---|---|---|---|---|---|---|---|---|---|---|---|---|---|---|
| SNP | Chr | Position (bp) | EA/OA | $\hat{\gamma}_o$ | SE | $\hat{\gamma}_f$ | SE | $\hat{\gamma}_m$ | SE | $\hat{\beta}_o$ | SE | $\hat{\beta}_f$ | SE | $\hat{\beta}_m$ | SE | $F$ | Strict |
| rs74082072 | 1 | 65970925 | C/T | 0.106908 | 0.022347 | -0.142039 | 0.041408 | -0.082673 | 0.037784 | 0.030792 | 0.018458 | -0.002653 | 0.036510 | -0.058579 | 0.033598 | 22.887 | No |
| rs2363767 | 1 | 202929639 | T/C | -0.076627 | 0.015412 | 0.036794 | 0.028513 | 0.094150 | 0.025672 | -0.002568 | 0.012574 | -0.018417 | 0.024753 | 0.015295 | 0.022548 | 24.720 | No |
| rs13432574 | 2 | 43544328 | G/A | -0.072611 | 0.015272 | 0.059057 | 0.028316 | 0.084425 | 0.025551 | -0.021592 | 0.012452 | 0.029779 | 0.024605 | 0.009305 | 0.022428 | 22.605 | No |
| rs876569 | 2 | 239032507 | C/T | 0.059003 | 0.012713 | -0.061234 | 0.023354 | -0.058681 | 0.020839 | 0.007334 | 0.010337 | 0.016246 | 0.020210 | -0.035151 | 0.018310 | 21.540 | No |
| rs1388500 | 3 | 68388365 | G/C | 0.059040 | 0.012800 | -0.037016 | 0.023612 | -0.069561 | 0.021153 | 0.005235 | 0.010439 | 0.012780 | 0.020607 | -0.026542 | 0.018669 | 21.275 | No |
| rs10114227 | 9 | 78215586 | C/T | 0.058025 | 0.012168 | -0.032823 | 0.022418 | -0.074638 | 0.020661 | 0.011011 | 0.009913 | -0.017832 | 0.019517 | 0.002655 | 0.018145 | 22.740 | No |

**Table S478:** Hourly income $\rightarrow$ Migraine (6 SNPs, 0 at the stricter selection threshold)

| | | | | Exposure | | | | | | Outcome | | | | | | | |
|---|---|---|---|---|---|---|---|---|---|---|---|---|---|---|---|---|---|
| SNP | Chr | Position (bp) | EA/OA | $\hat{\gamma}_o$ | SE | $\hat{\gamma}_f$ | SE | $\hat{\gamma}_m$ | SE | $\hat{\beta}_o$ | SE | $\hat{\beta}_f$ | SE | $\hat{\beta}_m$ | SE | $F$ | Strict |
| rs74082072 | 1 | 65970925 | C/T | 0.106908 | 0.022347 | -0.142039 | 0.041408 | -0.082673 | 0.037784 | 0.001699 | 0.005988 | 0.011062 | 0.011989 | -0.019167 | 0.011076 | 22.887 | No |
| rs2363767 | 1 | 202929639 | T/C | -0.076627 | 0.015412 | 0.036794 | 0.028513 | 0.094150 | 0.025672 | -0.000418 | 0.004121 | -0.008241 | 0.008202 | 0.009365 | 0.007517 | 24.720 | No |
| rs13432574 | 2 | 43544328 | G/A | -0.072611 | 0.015272 | 0.059057 | 0.028316 | 0.084425 | 0.025551 | 0.002336 | 0.004094 | 0.005419 | 0.008150 | -0.010673 | 0.007446 | 22.605 | No |
| rs876569 | 2 | 239032507 | C/T | 0.059003 | 0.012713 | -0.061234 | 0.023354 | -0.058681 | 0.020839 | 0.000112 | 0.003391 | 0.006150 | 0.006704 | -0.006126 | 0.006076 | 21.540 | No |
| rs1388500 | 3 | 68388365 | G/C | 0.059040 | 0.012800 | -0.037016 | 0.023612 | -0.069561 | 0.021153 | -0.005354 | 0.003427 | -0.000768 | 0.006789 | 0.011398 | 0.006146 | 21.275 | No |
| rs10114227 | 9 | 78215586 | C/T | 0.058025 | 0.012168 | -0.032823 | 0.022418 | -0.074638 | 0.020661 | 0.000567 | 0.003227 | -0.009892 | 0.006445 | 0.008169 | 0.006017 | 22.740 | No |

**Table S479:** Hourly income $\rightarrow$ Morningness (6 SNPs, 0 at the stricter selection threshold)

| | | | | Exposure | | | | | | Outcome | | | | | | | |
|---|---|---|---|---|---|---|---|---|---|---|---|---|---|---|---|---|---|
| SNP | Chr | Position (bp) | EA/OA | $\hat{\gamma}_o$ | SE | $\hat{\gamma}_f$ | SE | $\hat{\gamma}_m$ | SE | $\hat{\beta}_o$ | SE | $\hat{\beta}_f$ | SE | $\hat{\beta}_m$ | SE | $F$ | Strict |
| rs74082072 | 1 | 65970925 | C/T | 0.106908 | 0.022347 | -0.142039 | 0.041408 | -0.082673 | 0.037784 | -0.007047 | 0.018792 | 0.021578 | 0.037670 | -0.016182 | 0.034791 | 22.887 | No |
| rs2363767 | 1 | 202929639 | T/C | -0.076627 | 0.015412 | 0.036794 | 0.028513 | 0.094150 | 0.025672 | 0.005365 | 0.012956 | -0.026322 | 0.025825 | 0.013455 | 0.023589 | 24.720 | No |
| rs13432574 | 2 | 43544328 | G/A | -0.072611 | 0.015272 | 0.059057 | 0.028316 | 0.084425 | 0.025551 | -0.011884 | 0.012834 | 0.025068 | 0.025679 | 0.000598 | 0.023470 | 22.605 | No |
| rs876569 | 2 | 239032507 | C/T | 0.059003 | 0.012713 | -0.061234 | 0.023354 | -0.058681 | 0.020839 | -0.002502 | 0.010626 | 0.028211 | 0.021112 | -0.024916 | 0.019153 | 21.540 | No |
| rs1388500 | 3 | 68388365 | G/C | 0.059040 | 0.012800 | -0.037016 | 0.023612 | -0.069561 | 0.021153 | -0.000599 | 0.010744 | -0.020268 | 0.021452 | 0.030124 | 0.019470 | 21.275 | No |
| rs10114227 | 9 | 78215586 | C/T | 0.058025 | 0.012168 | -0.032823 | 0.022418 | -0.074638 | 0.020661 | 0.013391 | 0.010144 | 0.011546 | 0.020283 | -0.034261 | 0.018929 | 22.740 | No |

**Table S480:** Hourly income $\rightarrow$ Myopia (6 SNPs, 0 at the stricter selection threshold)

| | | | | Exposure | | | | | | Outcome | | | | | | | |
|---|---|---|---|---|---|---|---|---|---|---|---|---|---|---|---|---|---|
| SNP | Chr | Position (bp) | EA/OA | $\hat{\gamma}_o$ | SE | $\hat{\gamma}_f$ | SE | $\hat{\gamma}_m$ | SE | $\hat{\beta}_o$ | SE | $\hat{\beta}_f$ | SE | $\hat{\beta}_m$ | SE | $F$ | Strict |
| rs74082072 | 1 | 65970925 | C/T | 0.106908 | 0.022347 | -0.142039 | 0.041408 | -0.082673 | 0.037784 | 0.006703 | 0.014022 | 0.018059 | 0.025009 | -0.028847 | 0.022552 | 22.887 | No |
| rs2363767 | 1 | 202929639 | T/C | -0.076627 | 0.015412 | 0.036794 | 0.028513 | 0.094150 | 0.025672 | -0.010255 | 0.009631 | 0.001176 | 0.016800 | 0.020894 | 0.015008 | 24.720 | No |
| rs13432574 | 2 | 43544328 | G/A | -0.072611 | 0.015272 | 0.059057 | 0.028316 | 0.084425 | 0.025551 | -0.000366 | 0.009485 | -0.011772 | 0.016700 | 0.017049 | 0.014929 | 22.605 | No |
| rs876569 | 2 | 239032507 | C/T | 0.059003 | 0.012713 | -0.061234 | 0.023354 | -0.058681 | 0.020839 | -0.008355 | 0.007969 | 0.013405 | 0.014082 | -0.000584 | 0.012490 | 21.540 | No |
| rs1388500 | 3 | 68388365 | G/C | 0.059040 | 0.012800 | -0.037016 | 0.023612 | -0.069561 | 0.021153 | -0.005255 | 0.007992 | -0.010227 | 0.014038 | 0.016675 | 0.012522 | 21.275 | No |
| rs10114227 | 9 | 78215586 | C/T | 0.058025 | 0.012168 | -0.032823 | 0.022418 | -0.074638 | 0.020661 | -0.000651 | 0.007529 | 0.008157 | 0.013233 | -0.008658 | 0.012222 | 22.740 | No |

**Table S481:** Hourly income → Neuroticism (6 SNPs, 0 at the stricter selection threshold)

| | | | | Exposure | | | | | | Outcome | | | | | | | |
|---|---|---|---|---|---|---|---|---|---|---|---|---|---|---|---|---|---|
| SNP | Chr | Position (bp) | EA/OA | $\hat{\gamma}_o$ | SE | $\hat{\gamma}_f$ | SE | $\hat{\gamma}_m$ | SE | $\hat{\beta}_o$ | SE | $\hat{\beta}_f$ | SE | $\hat{\beta}_m$ | SE | $F$ | Strict |
| rs74082072 | 1 | 65970925 | C/T | 0.106908 | 0.022347 | -0.142039 | 0.041408 | -0.082673 | 0.037784 | -0.000543 | 0.020665 | 0.007979 | 0.040975 | -0.021441 | 0.038189 | 22.887 | No |
| rs2363767 | 1 | 202929639 | T/C | -0.076627 | 0.015412 | 0.036794 | 0.028513 | 0.094150 | 0.025672 | 0.012031 | 0.014262 | 0.043228 | 0.028047 | -0.061913 | 0.025542 | 24.720 | No |
| rs13432574 | 2 | 43544328 | G/A | -0.072611 | 0.015272 | 0.059057 | 0.028316 | 0.084425 | 0.025551 | 0.023847 | 0.014177 | -0.012860 | 0.027881 | -0.010472 | 0.025387 | 22.605 | No |
| rs876569 | 2 | 239032507 | C/T | 0.059003 | 0.012713 | -0.061234 | 0.023354 | -0.058681 | 0.020839 | -0.006056 | 0.011688 | 0.017581 | 0.022962 | 0.001181 | 0.020825 | 21.540 | No |
| rs1388500 | 3 | 68388365 | G/C | 0.059040 | 0.012800 | -0.037016 | 0.023612 | -0.069561 | 0.021153 | -0.009255 | 0.011835 | 0.004449 | 0.023405 | 0.004799 | 0.021166 | 21.275 | No |
| rs10114227 | 9 | 78215586 | C/T | 0.058025 | 0.012168 | -0.032823 | 0.022418 | -0.074638 | 0.020661 | 0.019692 | 0.011202 | -0.023098 | 0.022221 | -0.013676 | 0.020724 | 22.740 | No |

**Table S482:** Hourly income → Non-HDL cholesterol (6 SNPs, 0 at the stricter selection threshold)

| | | | | Exposure | | | | | | Outcome | | | | | | | |
|---|---|---|---|---|---|---|---|---|---|---|---|---|---|---|---|---|---|
| SNP | Chr | Position (bp) | EA/OA | $\hat{\gamma}_o$ | SE | $\hat{\gamma}_f$ | SE | $\hat{\gamma}_m$ | SE | $\hat{\beta}_o$ | SE | $\hat{\beta}_f$ | SE | $\hat{\beta}_m$ | SE | $F$ | Strict |
| rs74082072 | 1 | 65970925 | C/T | 0.106908 | 0.022347 | -0.142039 | 0.041408 | -0.082673 | 0.037784 | -0.004888 | 0.018984 | 0.009350 | 0.038346 | -0.008588 | 0.035389 | 22.887 | No |
| rs2363767 | 1 | 202929639 | T/C | -0.076627 | 0.015412 | 0.036794 | 0.028513 | 0.094150 | 0.025672 | 0.008024 | 0.013056 | 0.036698 | 0.026278 | -0.058249 | 0.024071 | 24.720 | No |
| rs13432574 | 2 | 43544328 | G/A | -0.072611 | 0.015272 | 0.059057 | 0.028316 | 0.084425 | 0.025551 | -0.008658 | 0.012953 | -0.028088 | 0.026133 | 0.047394 | 0.023892 | 22.605 | No |
| rs876569 | 2 | 239032507 | C/T | 0.059003 | 0.012713 | -0.061234 | 0.023354 | -0.058681 | 0.020839 | -0.001303 | 0.010671 | -0.035233 | 0.021388 | 0.030874 | 0.019476 | 21.540 | No |
| rs1388500 | 3 | 68388365 | G/C | 0.059040 | 0.012800 | -0.037016 | 0.023612 | -0.069561 | 0.021153 | -0.010984 | 0.010806 | 0.023265 | 0.021639 | 0.000199 | 0.019705 | 21.275 | No |
| rs10114227 | 9 | 78215586 | C/T | 0.058025 | 0.012168 | -0.032823 | 0.022418 | -0.074638 | 0.020661 | -0.003030 | 0.010266 | 0.007641 | 0.020548 | 0.018417 | 0.019210 | 22.740 | No |

**Table S483:** Hourly income → Number of children (6 SNPs, 0 at the stricter selection threshold)

| | | | | Exposure | | | | | | Outcome | | | | | | | |
|---|---|---|---|---|---|---|---|---|---|---|---|---|---|---|---|---|---|
| SNP | Chr | Position (bp) | EA/OA | $\hat{\gamma}_o$ | SE | $\hat{\gamma}_f$ | SE | $\hat{\gamma}_m$ | SE | $\hat{\beta}_o$ | SE | $\hat{\beta}_f$ | SE | $\hat{\beta}_m$ | SE | $F$ | Strict |
| rs74082072 | 1 | 65970925 | C/T | 0.106908 | 0.022347 | -0.142039 | 0.041408 | -0.082673 | 0.037784 | 0.021550 | 0.018611 | -0.002166 | 0.037319 | -0.047845 | 0.034466 | 22.887 | No |
| rs2363767 | 1 | 202929639 | T/C | -0.076627 | 0.015412 | 0.036794 | 0.028513 | 0.094150 | 0.025672 | 0.016303 | 0.012819 | -0.008542 | 0.025580 | -0.027239 | 0.023375 | 24.720 | No |
| rs13432574 | 2 | 43544328 | G/A | -0.072611 | 0.015272 | 0.059057 | 0.028316 | 0.084425 | 0.025551 | 0.021923 | 0.012705 | 0.011390 | 0.025436 | -0.046599 | 0.023254 | 22.605 | No |
| rs876569 | 2 | 239032507 | C/T | 0.059003 | 0.012713 | -0.061234 | 0.023354 | -0.058681 | 0.020839 | 0.005934 | 0.010517 | -0.003197 | 0.020922 | -0.013531 | 0.018984 | 21.540 | No |
| rs1388500 | 3 | 68388365 | G/C | 0.059040 | 0.012800 | -0.037016 | 0.023612 | -0.069561 | 0.021153 | -0.011610 | 0.010633 | 0.016443 | 0.021264 | 0.009958 | 0.019302 | 21.275 | No |
| rs10114227 | 9 | 78215586 | C/T | 0.058025 | 0.012168 | -0.032823 | 0.022418 | -0.074638 | 0.020661 | 0.007868 | 0.010047 | 0.005415 | 0.020106 | -0.020357 | 0.018764 | 22.740 | No |

**Table S484:** Hourly income → Self-rated health (6 SNPs, 0 at the stricter selection threshold)

| | | | | Exposure | | | | | | Outcome | | | | | | | |
|---|---|---|---|---|---|---|---|---|---|---|---|---|---|---|---|---|---|
| SNP | Chr | Position (bp) | EA/OA | $\hat{\gamma}_o$ | SE | $\hat{\gamma}_f$ | SE | $\hat{\gamma}_m$ | SE | $\hat{\beta}_o$ | SE | $\hat{\beta}_f$ | SE | $\hat{\beta}_m$ | SE | $F$ | Strict |
| rs74082072 | 1 | 65970925 | C/T | 0.106908 | 0.022347 | -0.142039 | 0.041408 | -0.082673 | 0.037784 | -0.019783 | 0.018691 | 0.004461 | 0.037470 | 0.031780 | 0.034632 | 22.887 | No |
| rs2363767 | 1 | 202929639 | T/C | -0.076627 | 0.015412 | 0.036794 | 0.028513 | 0.094150 | 0.025672 | -0.000100 | 0.012875 | -0.021511 | 0.025684 | 0.006978 | 0.023463 | 24.720 | No |
| rs13432574 | 2 | 43544328 | G/A | -0.072611 | 0.015272 | 0.059057 | 0.028316 | 0.084425 | 0.025551 | -0.020665 | 0.012755 | -0.006024 | 0.025499 | 0.033632 | 0.023312 | 22.605 | No |
| rs876569 | 2 | 239032507 | C/T | 0.059003 | 0.012713 | -0.061234 | 0.023354 | -0.058681 | 0.020839 | -0.013389 | 0.010545 | 0.004211 | 0.020964 | 0.015168 | 0.019034 | 21.540 | No |
| rs1388500 | 3 | 68388365 | G/C | 0.059040 | 0.012800 | -0.037016 | 0.023612 | -0.069561 | 0.021153 | 0.005052 | 0.010667 | -0.013248 | 0.021314 | 0.008522 | 0.019359 | 21.275 | No |
| rs10114227 | 9 | 78215586 | C/T | 0.058025 | 0.012168 | -0.032823 | 0.022418 | -0.074638 | 0.020661 | -0.003364 | 0.010096 | 0.007674 | 0.020168 | -0.000851 | 0.018830 | 22.740 | No |

**Table S485:** Hourly income → Subjective well-being (6 SNPs, 0 at the stricter selection threshold)

| | | | | Exposure | | | | | | Outcome | | | | | | | |
|---|---|---|---|---|---|---|---|---|---|---|---|---|---|---|---|---|---|
| SNP | Chr | Position (bp) | EA/OA | $\hat{\gamma}_o$ | SE | $\hat{\gamma}_f$ | SE | $\hat{\gamma}_m$ | SE | $\hat{\beta}_o$ | SE | $\hat{\beta}_f$ | SE | $\hat{\beta}_m$ | SE | $F$ | Strict |
| rs74082072 | 1 | 65970925 | C/T | 0.106908 | 0.022347 | -0.142039 | 0.041408 | -0.082673 | 0.037784 | -0.033928 | 0.030183 | -0.020764 | 0.059178 | 0.078763 | 0.054100 | 22.887 | No |
| rs2363767 | 1 | 202929639 | T/C | -0.076627 | 0.015412 | 0.036794 | 0.028513 | 0.094150 | 0.025672 | 0.009952 | 0.020673 | 0.012801 | 0.040144 | -0.024414 | 0.037080 | 24.720 | No |
| rs13432574 | 2 | 43544328 | G/A | -0.072611 | 0.015272 | 0.059057 | 0.028316 | 0.084425 | 0.025551 | -0.061237 | 0.020331 | 0.095935 | 0.040133 | 0.009506 | 0.037241 | 22.605 | No |
| rs876569 | 2 | 239032507 | C/T | 0.059003 | 0.012713 | -0.061234 | 0.023354 | -0.058681 | 0.020839 | -0.005372 | 0.017174 | -0.002926 | 0.033574 | -0.000954 | 0.030847 | 21.540 | No |
| rs1388500 | 3 | 68388365 | G/C | 0.059040 | 0.012800 | -0.037016 | 0.023612 | -0.069561 | 0.021153 | -0.025933 | 0.017297 | 0.021650 | 0.034086 | 0.027320 | 0.031345 | 21.275 | No |
| rs10114227 | 9 | 78215586 | C/T | 0.058025 | 0.012168 | -0.032823 | 0.022418 | -0.074638 | 0.020661 | -0.010783 | 0.016325 | 0.002647 | 0.032289 | 0.020547 | 0.030101 | 22.740 | No |

**Table S486:** Hourly income → Systolic blood pressure (6 SNPs, 0 at the stricter selection threshold)

| | | | | Exposure | | | | | | Outcome | | | | | | | |
|---|---|---|---|---|---|---|---|---|---|---|---|---|---|---|---|---|---|
| SNP | Chr | Position (bp) | EA/OA | $\hat{\gamma}_o$ | SE | $\hat{\gamma}_f$ | SE | $\hat{\gamma}_m$ | SE | $\hat{\beta}_o$ | SE | $\hat{\beta}_f$ | SE | $\hat{\beta}_m$ | SE | $F$ | Strict |
| rs74082072 | 1 | 65970925 | C/T | 0.106908 | 0.022347 | -0.142039 | 0.041408 | -0.082673 | 0.037784 | 0.020248 | 0.018654 | -0.052897 | 0.037561 | 0.020407 | 0.034782 | 22.887 | No |
| rs2363767 | 1 | 202929639 | T/C | -0.076627 | 0.015412 | 0.036794 | 0.028513 | 0.094150 | 0.025672 | -0.005240 | 0.012845 | 0.032868 | 0.025814 | -0.015770 | 0.023618 | 24.720 | No |
| rs13432574 | 2 | 43544328 | G/A | -0.072611 | 0.015272 | 0.059057 | 0.028316 | 0.084425 | 0.025551 | 0.015560 | 0.012722 | -0.040334 | 0.025716 | 0.008672 | 0.023521 | 22.605 | No |
| rs876569 | 2 | 239032507 | C/T | 0.059003 | 0.012713 | -0.061234 | 0.023354 | -0.058681 | 0.020839 | -0.023147 | 0.010499 | 0.036358 | 0.021082 | 0.013824 | 0.019168 | 21.540 | No |
| rs1388500 | 3 | 68388365 | G/C | 0.059040 | 0.012800 | -0.037016 | 0.023612 | -0.069561 | 0.021153 | -0.001769 | 0.010633 | -0.009925 | 0.021394 | 0.013591 | 0.019484 | 21.275 | No |
| rs10114227 | 9 | 78215586 | C/T | 0.058025 | 0.012168 | -0.032823 | 0.022418 | -0.074638 | 0.020661 | -0.012707 | 0.010087 | 0.005072 | 0.020280 | 0.020527 | 0.018954 | 22.740 | No |

### Household income

**Table S487:** Household income $\rightarrow$ Age at first birth (7 SNPs, 0 at the stricter selection threshold)

| | | | | Exposure | | | | | | Outcome | | | | | | | |
|---|---|---|---|---|---|---|---|---|---|---|---|---|---|---|---|---|---|
| SNP | Chr | Position (bp) | EA/OA | $\hat{\gamma}_o$ | SE | $\hat{\gamma}_f$ | SE | $\hat{\gamma}_m$ | SE | $\hat{\beta}_o$ | SE | $\hat{\beta}_f$ | SE | $\hat{\beta}_m$ | SE | $F$ | Strict |
| rs142573105 | 3 | 178220374 | C/G | 0.111577 | 0.022461 | -0.128603 | 0.044028 | -0.101079 | 0.040274 | -0.040308 | 0.034866 | 0.073429 | 0.072132 | -0.011568 | 0.065513 | 24.677 | No |
| rs9371371 | 6 | 155625104 | G/A | 0.050696 | 0.010417 | -0.042846 | 0.020789 | -0.054484 | 0.018775 | 0.022756 | 0.016378 | -0.064215 | 0.034575 | 0.023641 | 0.031338 | 23.684 | No |
| rs61742642 | 14 | 76964655 | T/C | 0.086363 | 0.018765 | -0.091201 | 0.037429 | -0.067432 | 0.035543 | 0.024991 | 0.029513 | -0.097658 | 0.061187 | 0.050046 | 0.057257 | 21.182 | No |
| rs4015945 | 14 | 86692220 | G/C | 0.048786 | 0.010254 | -0.067778 | 0.019910 | -0.022387 | 0.017965 | 0.019006 | 0.016261 | -0.018942 | 0.032794 | -0.012782 | 0.029316 | 22.636 | No |
| rs10502367 | 18 | 8467834 | G/A | 0.130824 | 0.026930 | -0.176352 | 0.053593 | -0.072642 | 0.050093 | 0.040899 | 0.043000 | 0.096776 | 0.089311 | -0.159230 | 0.083983 | 23.599 | No |
| rs117612052 | 21 | 23063411 | T/C | -0.210438 | 0.045900 | 0.327702 | 0.088291 | 0.128895 | 0.082335 | -0.034066 | 0.072700 | 0.196246 | 0.143811 | -0.112884 | 0.131419 | 21.020 | No |
| rs62219060 | 21 | 37029265 | C/T | 0.206078 | 0.043539 | -0.100758 | 0.083199 | -0.294520 | 0.077659 | 0.007563 | 0.068375 | -0.137410 | 0.134249 | 0.148614 | 0.122900 | 22.403 | No |

**Table S488:** Household income $\rightarrow$ Age at menarche (7 SNPs, 0 at the stricter selection threshold)

| | | | | Exposure | | | | | | Outcome | | | | | | | |
|---|---|---|---|---|---|---|---|---|---|---|---|---|---|---|---|---|---|
| SNP | Chr | Position (bp) | EA/OA | $\hat{\gamma}_o$ | SE | $\hat{\gamma}_f$ | SE | $\hat{\gamma}_m$ | SE | $\hat{\beta}_o$ | SE | $\hat{\beta}_f$ | SE | $\hat{\beta}_m$ | SE | $F$ | Strict |
| rs142573105 | 3 | 178220374 | C/G | 0.111577 | 0.022461 | -0.128603 | 0.044028 | -0.101079 | 0.040274 | -0.021158 | 0.029788 | 0.001880 | 0.058641 | 0.055703 | 0.053665 | 24.677 | No |
| rs9371371 | 6 | 155625104 | G/A | 0.050696 | 0.010417 | -0.042846 | 0.020789 | -0.054484 | 0.018775 | -0.020236 | 0.014118 | 0.029025 | 0.028240 | 0.001554 | 0.025356 | 23.684 | No |
| rs61742642 | 14 | 76964655 | T/C | 0.086363 | 0.018765 | -0.091201 | 0.037429 | -0.067432 | 0.035543 | 0.008064 | 0.025265 | -0.006556 | 0.049471 | 0.009140 | 0.046389 | 21.182 | No |
| rs4015945 | 14 | 86692220 | G/C | 0.048786 | 0.010254 | -0.067778 | 0.019910 | -0.022387 | 0.017965 | -0.006047 | 0.013846 | -0.000891 | 0.027015 | 0.017856 | 0.024119 | 22.636 | No |
| rs10502367 | 18 | 8467834 | G/A | 0.130824 | 0.026930 | -0.176352 | 0.053593 | -0.072642 | 0.050093 | -0.050978 | 0.036861 | 0.113484 | 0.073940 | -0.045209 | 0.069384 | 23.599 | No |
| rs117612052 | 21 | 23063411 | T/C | -0.210438 | 0.045900 | 0.327702 | 0.088291 | 0.128895 | 0.082335 | 0.137206 | 0.062682 | -0.072717 | 0.125788 | -0.170831 | 0.114410 | 21.020 | No |
| rs62219060 | 21 | 37029265 | C/T | 0.206078 | 0.043539 | -0.100758 | 0.083199 | -0.294520 | 0.077659 | 0.097894 | 0.058596 | -0.160742 | 0.112640 | -0.000858 | 0.103240 | 22.403 | No |

**Table S489:** Household income $\rightarrow$ Asthma (7 SNPs, 0 at the stricter selection threshold)

| | | | | Exposure | | | | | | Outcome | | | | | | | |
|---|---|---|---|---|---|---|---|---|---|---|---|---|---|---|---|---|---|
| SNP | Chr | Position (bp) | EA/OA | $\hat{\gamma}_o$ | SE | $\hat{\gamma}_f$ | SE | $\hat{\gamma}_m$ | SE | $\hat{\beta}_o$ | SE | $\hat{\beta}_f$ | SE | $\hat{\beta}_m$ | SE | $F$ | Strict |
| rs142573105 | 3 | 178220374 | C/G | 0.111577 | 0.022461 | -0.128603 | 0.044028 | -0.101079 | 0.040274 | 0.015388 | 0.008478 | -0.015025 | 0.016843 | -0.017970 | 0.015523 | 24.677 | No |
| rs9371371 | 6 | 155625104 | G/A | 0.050696 | 0.010417 | -0.042846 | 0.020789 | -0.054484 | 0.018775 | 0.005295 | 0.003977 | -0.017484 | 0.008019 | 0.008567 | 0.007258 | 23.684 | No |
| rs61742642 | 14 | 76964655 | T/C | 0.086363 | 0.018765 | -0.091201 | 0.037429 | -0.067432 | 0.035543 | 0.002907 | 0.007113 | -0.018065 | 0.014393 | 0.009961 | 0.013599 | 21.182 | No |
| rs4015945 | 14 | 86692220 | G/C | 0.048786 | 0.010254 | -0.067778 | 0.019910 | -0.022387 | 0.017965 | -0.002130 | 0.003920 | 0.010866 | 0.007697 | -0.007690 | 0.006962 | 22.636 | No |
| rs10502367 | 18 | 8467834 | G/A | 0.130824 | 0.026930 | -0.176352 | 0.053593 | -0.072642 | 0.050093 | 0.002739 | 0.010249 | 0.005996 | 0.020613 | -0.017183 | 0.019353 | 23.599 | No |
| rs117612052 | 21 | 23063411 | T/C | -0.210438 | 0.045900 | 0.327702 | 0.088291 | 0.128895 | 0.082335 | -0.001286 | 0.017515 | -0.014820 | 0.033866 | 0.021999 | 0.031646 | 21.020 | No |
| rs62219060 | 21 | 37029265 | C/T | 0.206078 | 0.043539 | -0.100758 | 0.083199 | -0.294520 | 0.077659 | 0.012546 | 0.016519 | -0.048708 | 0.031961 | 0.032245 | 0.029812 | 22.403 | No |

**Table S490:** Household income $\rightarrow$ BMI (7 SNPs, 0 at the stricter selection threshold)

| | | | | Exposure | | | | | | Outcome | | | | | | | |
|---|---|---|---|---|---|---|---|---|---|---|---|---|---|---|---|---|---|
| SNP | Chr | Position (bp) | EA/OA | $\hat{\gamma}_o$ | SE | $\hat{\gamma}_f$ | SE | $\hat{\gamma}_m$ | SE | $\hat{\beta}_o$ | SE | $\hat{\beta}_f$ | SE | $\hat{\beta}_m$ | SE | $F$ | Strict |
| rs142573105 | 3 | 178220374 | C/G | 0.111577 | 0.022461 | -0.128603 | 0.044028 | -0.101079 | 0.040274 | 0.034511 | 0.021969 | -0.015917 | 0.044041 | -0.048338 | 0.040757 | 24.677 | No |
| rs9371371 | 6 | 155625104 | G/A | 0.050696 | 0.010417 | -0.042846 | 0.020789 | -0.054484 | 0.018775 | 0.021414 | 0.010226 | -0.031203 | 0.020873 | -0.016718 | 0.018953 | 23.684 | No |
| rs61742642 | 14 | 76964655 | T/C | 0.086363 | 0.018765 | -0.091201 | 0.037429 | -0.067432 | 0.035543 | -0.012053 | 0.018495 | 0.031850 | 0.037743 | 0.008599 | 0.035710 | 21.182 | No |
| rs4015945 | 14 | 86692220 | G/C | 0.048786 | 0.010254 | -0.067778 | 0.019910 | -0.022387 | 0.017965 | -0.008772 | 0.010080 | 0.010755 | 0.020036 | 0.000915 | 0.018189 | 22.636 | No |
| rs10502367 | 18 | 8467834 | G/A | 0.130824 | 0.026930 | -0.176352 | 0.053593 | -0.072642 | 0.050093 | 0.005907 | 0.026636 | 0.006807 | 0.053787 | -0.001180 | 0.050473 | 23.599 | No |
| rs117612052 | 21 | 23063411 | T/C | -0.210438 | 0.045900 | 0.327702 | 0.088291 | 0.128895 | 0.082335 | 0.034811 | 0.045201 | -0.016044 | 0.088581 | -0.010934 | 0.082865 | 21.020 | No |
| rs62219060 | 21 | 37029265 | C/T | 0.206078 | 0.043539 | -0.100758 | 0.083199 | -0.294520 | 0.077659 | -0.025339 | 0.042909 | 0.073731 | 0.083927 | -0.007096 | 0.078402 | 22.403 | No |

**Table S491:** Household income $\rightarrow$ Cigarettes per day (7 SNPs, 0 at the stricter selection threshold)

| | | | | Exposure | | | | | | Outcome | | | | | | | |
|---|---|---|---|---|---|---|---|---|---|---|---|---|---|---|---|---|---|
| SNP | Chr | Position (bp) | EA/OA | $\hat{\gamma}_o$ | SE | $\hat{\gamma}_f$ | SE | $\hat{\gamma}_m$ | SE | $\hat{\beta}_o$ | SE | $\hat{\beta}_f$ | SE | $\hat{\beta}_m$ | SE | $F$ | Strict |
| rs142573105 | 3 | 178220374 | C/G | 0.111577 | 0.022461 | -0.128603 | 0.044028 | -0.101079 | 0.040274 | 0.011844 | 0.041763 | -0.051418 | 0.086147 | 0.009650 | 0.079626 | 24.677 | No |
| rs9371371 | 6 | 155625104 | G/A | 0.050696 | 0.010417 | -0.042846 | 0.020789 | -0.054484 | 0.018775 | -0.000068 | 0.019288 | -0.049781 | 0.040517 | 0.053981 | 0.036739 | 23.684 | No |
| rs61742642 | 14 | 76964655 | T/C | 0.086363 | 0.018765 | -0.091201 | 0.037429 | -0.067432 | 0.035543 | -0.014532 | 0.034221 | 0.063471 | 0.073522 | -0.028324 | 0.070642 | 21.182 | No |
| rs4015945 | 14 | 86692220 | G/C | 0.048786 | 0.010254 | -0.067778 | 0.019910 | -0.022387 | 0.017965 | 0.025850 | 0.018946 | -0.023108 | 0.040112 | -0.028031 | 0.036411 | 22.636 | No |
| rs10502367 | 18 | 8467834 | G/A | 0.130824 | 0.026930 | -0.176352 | 0.053593 | -0.072642 | 0.050093 | -0.012243 | 0.048116 | -0.072210 | 0.107812 | 0.123939 | 0.097821 | 23.599 | No |
| rs117612052 | 21 | 23063411 | T/C | -0.210438 | 0.045900 | 0.327702 | 0.088291 | 0.128895 | 0.082335 | 0.023509 | 0.084990 | 0.070929 | 0.184932 | -0.124255 | 0.167334 | 21.020 | No |
| rs62219060 | 21 | 37029265 | C/T | 0.206078 | 0.043539 | -0.100758 | 0.083199 | -0.294520 | 0.077659 | 0.039764 | 0.080491 | -0.118577 | 0.170851 | 0.063882 | 0.162422 | 22.403 | No |

**Table S492:** Household income $\rightarrow$ Cognitive performance (7 SNPs, 0 at the stricter selection threshold)

| | | | | Exposure | | | | | | Outcome | | | | | | | |
|---|---|---|---|---|---|---|---|---|---|---|---|---|---|---|---|---|---|
| SNP | Chr | Position (bp) | EA/OA | $\hat{\gamma}_o$ | SE | $\hat{\gamma}_f$ | SE | $\hat{\gamma}_m$ | SE | $\hat{\beta}_o$ | SE | $\hat{\beta}_f$ | SE | $\hat{\beta}_m$ | SE | $F$ | Strict |
| rs142573105 | 3 | 178220374 | C/G | 0.111577 | 0.022461 | -0.128603 | 0.044028 | -0.101079 | 0.040274 | -0.002117 | 0.034839 | -0.073901 | 0.069869 | 0.040067 | 0.065438 | 24.677 | No |
| rs9371371 | 6 | 155625104 | G/A | 0.050696 | 0.010417 | -0.042846 | 0.020789 | -0.054484 | 0.018775 | 0.045891 | 0.016517 | -0.060093 | 0.032955 | -0.019161 | 0.030253 | 23.684 | No |
| rs61742642 | 14 | 76964655 | T/C | 0.086363 | 0.018765 | -0.091201 | 0.037429 | -0.067432 | 0.035543 | 0.022047 | 0.029652 | 0.054341 | 0.059650 | -0.090295 | 0.056079 | 21.182 | No |
| rs4015945 | 14 | 86692220 | G/C | 0.048786 | 0.010254 | -0.067778 | 0.019910 | -0.022387 | 0.017965 | 0.019424 | 0.016231 | -0.032313 | 0.031572 | -0.007607 | 0.028935 | 22.636 | No |
| rs10502367 | 18 | 8467834 | G/A | 0.130824 | 0.026930 | -0.176352 | 0.053593 | -0.072642 | 0.050093 | 0.093286 | 0.044669 | -0.131259 | 0.087311 | -0.033414 | 0.082586 | 23.599 | No |
| rs117612052 | 21 | 23063411 | T/C | -0.210438 | 0.045900 | 0.327702 | 0.088291 | 0.128895 | 0.082335 | -0.117681 | 0.074345 | 0.117522 | 0.151655 | 0.084707 | 0.137256 | 21.020 | No |
| rs62219060 | 21 | 37029265 | C/T | 0.206078 | 0.043539 | -0.100758 | 0.083199 | -0.294520 | 0.077659 | 0.016787 | 0.068889 | -0.036837 | 0.138405 | -0.015186 | 0.130431 | 22.403 | No |

**Table S493:** Household income → Depressive symptoms (7 SNPs, 0 at the stricter selection threshold)

| | | | | Exposure | | | | | | Outcome | | | | | | | |
|---|---|---|---|---|---|---|---|---|---|---|---|---|---|---|---|---|---|
| SNP | Chr | Position (bp) | EA/OA | $\hat{\gamma}_o$ | SE | $\hat{\gamma}_f$ | SE | $\hat{\gamma}_m$ | SE | $\hat{\beta}_o$ | SE | $\hat{\beta}_f$ | SE | $\hat{\beta}_m$ | SE | $F$ | Strict |
| rs142573105 | 3 | 178220374 | C/G | 0.111577 | 0.022461 | -0.128603 | 0.044028 | -0.101079 | 0.040274 | -0.014721 | 0.023497 | -0.064422 | 0.046891 | 0.107062 | 0.043361 | 24.677 | No |
| rs9371371 | 6 | 155625104 | G/A | 0.050696 | 0.010417 | -0.042846 | 0.020789 | -0.054484 | 0.018775 | -0.001352 | 0.011055 | -0.001345 | 0.022391 | 0.006149 | 0.020274 | 23.684 | No |
| rs61742642 | 14 | 76964655 | T/C | 0.086363 | 0.018765 | -0.091201 | 0.037429 | -0.067432 | 0.035543 | -0.007983 | 0.019763 | -0.023266 | 0.039977 | 0.035267 | 0.037809 | 21.182 | No |
| rs4015945 | 14 | 86692220 | G/C | 0.048786 | 0.010254 | -0.067778 | 0.019910 | -0.022387 | 0.017965 | 0.009861 | 0.010891 | -0.011915 | 0.021388 | -0.011651 | 0.019333 | 22.636 | No |
| rs10502367 | 18 | 8467834 | G/A | 0.130824 | 0.026930 | -0.176352 | 0.053593 | -0.072642 | 0.050093 | -0.020479 | 0.028517 | 0.109228 | 0.057681 | -0.077572 | 0.054139 | 23.599 | No |
| rs117612052 | 21 | 23063411 | T/C | -0.210438 | 0.045900 | 0.327702 | 0.088291 | 0.128895 | 0.082335 | 0.026404 | 0.048065 | -0.069105 | 0.094770 | 0.004661 | 0.087763 | 21.020 | No |
| rs62219060 | 21 | 37029265 | C/T | 0.206078 | 0.043539 | -0.100758 | 0.083199 | -0.294520 | 0.077659 | -0.033859 | 0.045921 | 0.151336 | 0.089679 | -0.072395 | 0.083099 | 22.403 | No |

**Table S494:** Household income → Diastolic blood pressure (7 SNPs, 0 at the stricter selection threshold)

| | | | | Exposure | | | | | | Outcome | | | | | | | |
|---|---|---|---|---|---|---|---|---|---|---|---|---|---|---|---|---|---|
| SNP | Chr | Position (bp) | EA/OA | $\hat{\gamma}_o$ | SE | $\hat{\gamma}_f$ | SE | $\hat{\gamma}_m$ | SE | $\hat{\beta}_o$ | SE | $\hat{\beta}_f$ | SE | $\hat{\beta}_m$ | SE | $F$ | Strict |
| rs142573105 | 3 | 178220374 | C/G | 0.111577 | 0.022461 | -0.128603 | 0.044028 | -0.101079 | 0.040274 | 0.000336 | 0.022738 | 0.022043 | 0.045728 | -0.019899 | 0.042169 | 24.677 | No |
| rs9371371 | 6 | 155625104 | G/A | 0.050696 | 0.010417 | -0.042846 | 0.020789 | -0.054484 | 0.018775 | 0.002840 | 0.010608 | -0.049688 | 0.021702 | 0.039884 | 0.019694 | 23.684 | No |
| rs61742642 | 14 | 76964655 | T/C | 0.086363 | 0.018765 | -0.091201 | 0.037429 | -0.067432 | 0.035543 | -0.025113 | 0.019105 | -0.003909 | 0.039055 | 0.059593 | 0.036950 | 21.182 | No |
| rs4015945 | 14 | 86692220 | G/C | 0.048786 | 0.010254 | -0.067778 | 0.019910 | -0.022387 | 0.017965 | -0.000097 | 0.010449 | 0.013017 | 0.020814 | -0.016970 | 0.018879 | 22.636 | No |
| rs10502367 | 18 | 8467834 | G/A | 0.130824 | 0.026930 | -0.176352 | 0.053593 | -0.072642 | 0.050093 | 0.012096 | 0.027531 | 0.089488 | 0.056001 | -0.095306 | 0.052705 | 23.599 | No |
| rs117612052 | 21 | 23063411 | T/C | -0.210438 | 0.045900 | 0.327702 | 0.088291 | 0.128895 | 0.082335 | 0.011980 | 0.047144 | -0.003201 | 0.091557 | -0.029429 | 0.085729 | 21.020 | No |
| rs62219060 | 21 | 37029265 | C/T | 0.206078 | 0.043539 | -0.100758 | 0.083199 | -0.294520 | 0.077659 | -0.007389 | 0.044355 | 0.042077 | 0.086844 | -0.024536 | 0.081233 | 22.403 | No |

**Table S495:** Household income → Drinks per week (7 SNPs, 0 at the stricter selection threshold)

| | | | | Exposure | | | | | | Outcome | | | | | | | |
|---|---|---|---|---|---|---|---|---|---|---|---|---|---|---|---|---|---|
| SNP | Chr | Position (bp) | EA/OA | $\hat{\gamma}_o$ | SE | $\hat{\gamma}_f$ | SE | $\hat{\gamma}_m$ | SE | $\hat{\beta}_o$ | SE | $\hat{\beta}_f$ | SE | $\hat{\beta}_m$ | SE | $F$ | Strict |
| rs142573105 | 3 | 178220374 | C/G | 0.111577 | 0.022461 | -0.128603 | 0.044028 | -0.101079 | 0.040274 | -0.024778 | 0.041346 | -0.024990 | 0.081056 | 0.012785 | 0.074532 | 24.677 | No |
| rs9371371 | 6 | 155625104 | G/A | 0.050696 | 0.010417 | -0.042846 | 0.020789 | -0.054484 | 0.018775 | 0.031281 | 0.018798 | -0.052578 | 0.038217 | -0.007222 | 0.034628 | 23.684 | No |
| rs61742642 | 14 | 76964655 | T/C | 0.086363 | 0.018765 | -0.091201 | 0.037429 | -0.067432 | 0.035543 | -0.031996 | 0.034032 | -0.044665 | 0.070479 | 0.119524 | 0.066610 | 21.182 | No |
| rs4015945 | 14 | 86692220 | G/C | 0.048786 | 0.010254 | -0.067778 | 0.019910 | -0.022387 | 0.017965 | -0.019753 | 0.018571 | 0.043904 | 0.035784 | 0.015713 | 0.032386 | 22.636 | No |
| rs10502367 | 18 | 8467834 | G/A | 0.130824 | 0.026930 | -0.176352 | 0.053593 | -0.072642 | 0.050093 | 0.035912 | 0.050217 | -0.086179 | 0.101984 | 0.014980 | 0.095738 | 23.599 | No |
| rs117612052 | 21 | 23063411 | T/C | -0.210438 | 0.045900 | 0.327702 | 0.088291 | 0.128895 | 0.082335 | 0.005467 | 0.076484 | -0.002119 | 0.152135 | 0.015515 | 0.142788 | 21.020 | No |
| rs62219060 | 21 | 37029265 | C/T | 0.206078 | 0.043539 | -0.100758 | 0.083199 | -0.294520 | 0.077659 | 0.055759 | 0.077648 | -0.116647 | 0.142426 | 0.005754 | 0.136481 | 22.403 | No |

**Table S496:** Household income → Eczema (7 SNPs, 0 at the stricter selection threshold)

| | | | | Exposure | | | | | | Outcome | | | | | | | |
|---|---|---|---|---|---|---|---|---|---|---|---|---|---|---|---|---|---|
| SNP | Chr | Position (bp) | EA/OA | $\hat{\gamma}_o$ | SE | $\hat{\gamma}_f$ | SE | $\hat{\gamma}_m$ | SE | $\hat{\beta}_o$ | SE | $\hat{\beta}_f$ | SE | $\hat{\beta}_m$ | SE | $F$ | Strict |
| rs142573105 | 3 | 178220374 | C/G | 0.111577 | 0.022461 | -0.128603 | 0.044028 | -0.101079 | 0.040274 | 0.003292 | 0.004215 | -0.004904 | 0.008404 | 0.001464 | 0.007762 | 24.677 | No |
| rs9371371 | 6 | 155625104 | G/A | 0.050696 | 0.010417 | -0.042846 | 0.020789 | -0.054484 | 0.018775 | 0.000696 | 0.001977 | -0.001135 | 0.003985 | 0.000372 | 0.003600 | 23.684 | No |
| rs61742642 | 14 | 76964655 | T/C | 0.086363 | 0.018765 | -0.091201 | 0.037429 | -0.067432 | 0.035543 | -0.000370 | 0.003553 | 0.015655 | 0.007153 | -0.015499 | 0.006742 | 21.182 | No |
| rs4015945 | 14 | 86692220 | G/C | 0.048786 | 0.010254 | -0.067778 | 0.019910 | -0.022387 | 0.017965 | -0.005634 | 0.001949 | 0.009674 | 0.003819 | 0.000123 | 0.003449 | 22.636 | No |
| rs10502367 | 18 | 8467834 | G/A | 0.130824 | 0.026930 | -0.176352 | 0.053593 | -0.072642 | 0.050093 | -0.006709 | 0.005071 | 0.001363 | 0.010153 | 0.010644 | 0.009544 | 23.599 | No |
| rs117612052 | 21 | 23063411 | T/C | -0.210438 | 0.045900 | 0.327702 | 0.088291 | 0.128895 | 0.082335 | -0.003535 | 0.008784 | -0.011928 | 0.016863 | 0.024348 | 0.015726 | 21.020 | No |
| rs62219060 | 21 | 37029265 | C/T | 0.206078 | 0.043539 | -0.100758 | 0.083199 | -0.294520 | 0.077659 | -0.001555 | 0.008178 | 0.004094 | 0.016015 | 0.000228 | 0.014871 | 22.403 | No |

**Table S497:** Household income → Educational attainment (7 SNPs, 0 at the stricter selection threshold)

| | | | | Exposure | | | | | | Outcome | | | | | | | |
|---|---|---|---|---|---|---|---|---|---|---|---|---|---|---|---|---|---|
| SNP | Chr | Position (bp) | EA/OA | $\hat{\gamma}_o$ | SE | $\hat{\gamma}_f$ | SE | $\hat{\gamma}_m$ | SE | $\hat{\beta}_o$ | SE | $\hat{\beta}_f$ | SE | $\hat{\beta}_m$ | SE | $F$ | Strict |
| rs142573105 | 3 | 178220374 | C/G | 0.111577 | 0.022461 | -0.128603 | 0.044028 | -0.101079 | 0.040274 | 0.042826 | 0.020906 | -0.026124 | 0.041377 | -0.073352 | 0.038258 | 24.677 | No |
| rs9371371 | 6 | 155625104 | G/A | 0.050696 | 0.010417 | -0.042846 | 0.020789 | -0.054484 | 0.018775 | 0.014380 | 0.009649 | -0.014138 | 0.019531 | -0.004441 | 0.017779 | 23.684 | No |
| rs61742642 | 14 | 76964655 | T/C | 0.086363 | 0.018765 | -0.091201 | 0.037429 | -0.067432 | 0.035543 | 0.030929 | 0.017552 | -0.042686 | 0.035390 | -0.013252 | 0.033564 | 21.182 | No |
| rs4015945 | 14 | 86692220 | G/C | 0.048786 | 0.010254 | -0.067778 | 0.019910 | -0.022387 | 0.017965 | 0.006165 | 0.009501 | -0.016943 | 0.018723 | 0.004316 | 0.017040 | 22.636 | No |
| rs10502367 | 18 | 8467834 | G/A | 0.130824 | 0.026930 | -0.176352 | 0.053593 | -0.072642 | 0.050093 | 0.078579 | 0.025292 | -0.129234 | 0.050590 | -0.011197 | 0.047555 | 23.599 | No |
| rs117612052 | 21 | 23063411 | T/C | -0.210438 | 0.045900 | 0.327702 | 0.088291 | 0.128895 | 0.082335 | -0.158099 | 0.043185 | 0.217867 | 0.082985 | 0.136993 | 0.078046 | 21.020 | No |
| rs62219060 | 21 | 37029265 | C/T | 0.206078 | 0.043539 | -0.100758 | 0.083199 | -0.294520 | 0.077659 | 0.040845 | 0.040804 | -0.048179 | 0.078542 | -0.044240 | 0.073435 | 22.403 | No |

**Table S498:** Household income → Ever smoked (7 SNPs, 0 at the stricter selection threshold)

| | | | | Exposure | | | | | | Outcome | | | | | | | |
|---|---|---|---|---|---|---|---|---|---|---|---|---|---|---|---|---|---|
| SNP | Chr | Position (bp) | EA/OA | $\hat{\gamma}_o$ | SE | $\hat{\gamma}_f$ | SE | $\hat{\gamma}_m$ | SE | $\hat{\beta}_o$ | SE | $\hat{\beta}_f$ | SE | $\hat{\beta}_m$ | SE | $F$ | Strict |
| rs142573105 | 3 | 178220374 | C/G | 0.111577 | 0.022461 | -0.128603 | 0.044028 | -0.101079 | 0.040274 | -0.001531 | 0.011181 | 0.013695 | 0.022432 | -0.013698 | 0.020742 | 24.677 | No |
| rs9371371 | 6 | 155625104 | G/A | 0.050696 | 0.010417 | -0.042846 | 0.020789 | -0.054484 | 0.018775 | -0.002739 | 0.005220 | 0.008750 | 0.010672 | -0.000845 | 0.009675 | 23.684 | No |
| rs61742642 | 14 | 76964655 | T/C | 0.086363 | 0.018765 | -0.091201 | 0.037429 | -0.067432 | 0.035543 | 0.002214 | 0.009379 | 0.002020 | 0.019232 | 0.000452 | 0.018166 | 21.182 | No |
| rs4015945 | 14 | 86692220 | G/C | 0.048786 | 0.010254 | -0.067778 | 0.019910 | -0.022387 | 0.017965 | -0.011026 | 0.005145 | 0.004296 | 0.010234 | 0.014332 | 0.009279 | 22.636 | No |
| rs10502367 | 18 | 8467834 | G/A | 0.130824 | 0.026930 | -0.176352 | 0.053593 | -0.072642 | 0.050093 | -0.029738 | 0.013521 | 0.001930 | 0.027443 | 0.053356 | 0.025749 | 23.599 | No |
| rs117612052 | 21 | 23063411 | T/C | -0.210438 | 0.045900 | 0.327702 | 0.088291 | 0.128895 | 0.082335 | 0.001054 | 0.023016 | 0.009172 | 0.045124 | 0.002451 | 0.042162 | 21.020 | No |
| rs62219060 | 21 | 37029265 | C/T | 0.206078 | 0.043539 | -0.100758 | 0.083199 | -0.294520 | 0.077659 | -0.011299 | 0.021789 | 0.024396 | 0.042713 | 0.000511 | 0.039881 | 22.403 | No |

**Table S499:** Household income → Ever used cannabis (7 SNPs, 0 at the stricter selection threshold)

| | | | | Exposure | | | | | | Outcome | | | | | | | |
|---|---|---|---|---|---|---|---|---|---|---|---|---|---|---|---|---|---|
| SNP | Chr | Position (bp) | EA/OA | $\hat{\gamma}_o$ | SE | $\hat{\gamma}_f$ | SE | $\hat{\gamma}_m$ | SE | $\hat{\beta}_o$ | SE | $\hat{\beta}_f$ | SE | $\hat{\beta}_m$ | SE | $F$ | Strict |
| rs142573105 | 3 | 178220374 | C/G | 0.111577 | 0.022461 | -0.128603 | 0.044028 | -0.101079 | 0.040274 | 0.015343 | 0.016132 | -0.019495 | 0.031759 | -0.012195 | 0.029219 | 24.677 | No |
| rs9371371 | 6 | 155625104 | G/A | 0.050696 | 0.010417 | -0.042846 | 0.020789 | -0.054484 | 0.018775 | 0.012095 | 0.007323 | -0.025976 | 0.014958 | 0.006376 | 0.013555 | 23.684 | No |
| rs61742642 | 14 | 76964655 | T/C | 0.086363 | 0.018765 | -0.091201 | 0.037429 | -0.067432 | 0.035543 | 0.027854 | 0.013286 | -0.075381 | 0.027584 | 0.021565 | 0.026074 | 21.182 | No |
| rs4015945 | 14 | 86692220 | G/C | 0.048786 | 0.010254 | -0.067778 | 0.019910 | -0.022387 | 0.017965 | -0.002620 | 0.007237 | -0.008457 | 0.014030 | 0.016308 | 0.012704 | 22.636 | No |
| rs10502367 | 18 | 8467834 | G/A | 0.130824 | 0.026930 | -0.176352 | 0.053593 | -0.072642 | 0.050093 | 0.036878 | 0.019595 | -0.061528 | 0.039889 | -0.004481 | 0.037459 | 23.599 | No |
| rs117612052 | 21 | 23063411 | T/C | -0.210438 | 0.045900 | 0.327702 | 0.088291 | 0.128895 | 0.082335 | 0.009383 | 0.029864 | -0.032112 | 0.059546 | 0.013346 | 0.055920 | 21.020 | No |
| rs62219060 | 21 | 37029265 | C/T | 0.206078 | 0.043539 | -0.100758 | 0.083199 | -0.294520 | 0.077659 | 0.017291 | 0.030324 | -0.012452 | 0.055750 | -0.011662 | 0.053421 | 22.403 | No |

**Table S500:** Household income → $FEV_1$ (7 SNPs, 0 at the stricter selection threshold)

| | | | | Exposure | | | | | | Outcome | | | | | | | |
|---|---|---|---|---|---|---|---|---|---|---|---|---|---|---|---|---|---|
| SNP | Chr | Position (bp) | EA/OA | $\hat{\gamma}_o$ | SE | $\hat{\gamma}_f$ | SE | $\hat{\gamma}_m$ | SE | $\hat{\beta}_o$ | SE | $\hat{\beta}_f$ | SE | $\hat{\beta}_m$ | SE | $F$ | Strict |
| rs142573105 | 3 | 178220374 | C/G | 0.111577 | 0.022461 | -0.128603 | 0.044028 | -0.101079 | 0.040274 | -0.032086 | 0.021004 | 0.020531 | 0.041757 | 0.026935 | 0.038655 | 24.677 | No |
| rs9371371 | 6 | 155625104 | G/A | 0.050696 | 0.010417 | -0.042846 | 0.020789 | -0.054484 | 0.018775 | -0.006982 | 0.009858 | -0.016918 | 0.019911 | 0.015879 | 0.018010 | 23.684 | No |
| rs61742642 | 14 | 76964655 | T/C | 0.086363 | 0.018765 | -0.091201 | 0.037429 | -0.067432 | 0.035543 | 0.021418 | 0.017701 | -0.016480 | 0.036000 | -0.022273 | 0.034036 | 21.182 | No |
| rs4015945 | 14 | 86692220 | G/C | 0.048786 | 0.010254 | -0.067778 | 0.019910 | -0.022387 | 0.017965 | 0.018678 | 0.009729 | -0.035339 | 0.019224 | -0.001294 | 0.017392 | 22.636 | No |
| rs10502367 | 18 | 8467834 | G/A | 0.130824 | 0.026930 | -0.176352 | 0.053593 | -0.072642 | 0.050093 | 0.028075 | 0.025463 | -0.007083 | 0.051329 | -0.028209 | 0.048293 | 23.599 | No |
| rs117612052 | 21 | 23063411 | T/C | -0.210438 | 0.045900 | 0.327702 | 0.088291 | 0.128895 | 0.082335 | -0.095634 | 0.043174 | 0.138003 | 0.083546 | 0.037668 | 0.077750 | 21.020 | No |
| rs62219060 | 21 | 37029265 | C/T | 0.206078 | 0.043539 | -0.100758 | 0.083199 | -0.294520 | 0.077659 | 0.078305 | 0.041207 | -0.027745 | 0.080244 | -0.127538 | 0.074982 | 22.403 | No |

**Table S501:** Household income → Hay fever (7 SNPs, 0 at the stricter selection threshold)

| | | | | Exposure | | | | | | Outcome | | | | | | | |
|---|---|---|---|---|---|---|---|---|---|---|---|---|---|---|---|---|---|
| SNP | Chr | Position (bp) | EA/OA | $\hat{\gamma}_o$ | SE | $\hat{\gamma}_f$ | SE | $\hat{\gamma}_m$ | SE | $\hat{\beta}_o$ | SE | $\hat{\beta}_f$ | SE | $\hat{\beta}_m$ | SE | $F$ | Strict |
| rs142573105 | 3 | 178220374 | C/G | 0.111577 | 0.022461 | -0.128603 | 0.044028 | -0.101079 | 0.040274 | 0.005011 | 0.009189 | -0.029205 | 0.018415 | 0.016344 | 0.016930 | 24.677 | No |
| rs9371371 | 6 | 155625104 | G/A | 0.050696 | 0.010417 | -0.042846 | 0.020789 | -0.054484 | 0.018775 | 0.008201 | 0.004303 | -0.009491 | 0.008844 | -0.006860 | 0.008047 | 23.684 | No |
| rs61742642 | 14 | 76964655 | T/C | 0.086363 | 0.018765 | -0.091201 | 0.037429 | -0.067432 | 0.035543 | 0.006658 | 0.007711 | 0.004396 | 0.015820 | -0.020885 | 0.015000 | 21.182 | No |
| rs4015945 | 14 | 86692220 | G/C | 0.048786 | 0.010254 | -0.067778 | 0.019910 | -0.022387 | 0.017965 | 0.006652 | 0.004236 | -0.002271 | 0.008550 | -0.009876 | 0.007769 | 22.636 | No |
| rs10502367 | 18 | 8467834 | G/A | 0.130824 | 0.026930 | -0.176352 | 0.053593 | -0.072642 | 0.050093 | 0.012776 | 0.011168 | -0.049199 | 0.022994 | 0.011291 | 0.021951 | 23.599 | No |
| rs117612052 | 21 | 23063411 | T/C | -0.210438 | 0.045900 | 0.327702 | 0.088291 | 0.128895 | 0.082335 | -0.000366 | 0.019214 | 0.004222 | 0.037744 | 0.010043 | 0.034931 | 21.020 | No |
| rs62219060 | 21 | 37029265 | C/T | 0.206078 | 0.043539 | -0.100758 | 0.083199 | -0.294520 | 0.077659 | -0.002423 | 0.017681 | -0.023273 | 0.034947 | 0.031575 | 0.032386 | 22.403 | No |

**Table S502:** Household income → HDL cholesterol (7 SNPs, 0 at the stricter selection threshold)

| | | | | Exposure | | | | | | Outcome | | | | | | | |
|---|---|---|---|---|---|---|---|---|---|---|---|---|---|---|---|---|---|
| SNP | Chr | Position (bp) | EA/OA | $\hat{\gamma}_o$ | SE | $\hat{\gamma}_f$ | SE | $\hat{\gamma}_m$ | SE | $\hat{\beta}_o$ | SE | $\hat{\beta}_f$ | SE | $\hat{\beta}_m$ | SE | $F$ | Strict |
| rs142573105 | 3 | 178220374 | C/G | 0.111577 | 0.022461 | -0.128603 | 0.044028 | -0.101079 | 0.040274 | -0.030760 | 0.023993 | 0.040909 | 0.048088 | -0.002677 | 0.044288 | 24.677 | No |
| rs9371371 | 6 | 155625104 | G/A | 0.050696 | 0.010417 | -0.042846 | 0.020789 | -0.054484 | 0.018775 | -0.006680 | 0.011124 | 0.001194 | 0.022654 | 0.026889 | 0.020592 | 23.684 | No |
| rs61742642 | 14 | 76964655 | T/C | 0.086363 | 0.018765 | -0.091201 | 0.037429 | -0.067432 | 0.035543 | 0.003550 | 0.019971 | -0.026858 | 0.040822 | 0.016229 | 0.038706 | 21.182 | No |
| rs4015945 | 14 | 86692220 | G/C | 0.048786 | 0.010254 | -0.067778 | 0.019910 | -0.022387 | 0.017965 | 0.024144 | 0.010961 | -0.052628 | 0.021725 | 0.014641 | 0.019723 | 22.636 | No |
| rs10502367 | 18 | 8467834 | G/A | 0.130824 | 0.026930 | -0.176352 | 0.053593 | -0.072642 | 0.050093 | 0.000656 | 0.028813 | 0.021105 | 0.058781 | -0.013041 | 0.055012 | 23.599 | No |
| rs117612052 | 21 | 23063411 | T/C | -0.210438 | 0.045900 | 0.327702 | 0.088291 | 0.128895 | 0.082335 | -0.064728 | 0.049410 | 0.127493 | 0.097839 | -0.010364 | 0.089746 | 21.020 | No |
| rs62219060 | 21 | 37029265 | C/T | 0.206078 | 0.043539 | -0.100758 | 0.083199 | -0.294520 | 0.077659 | 0.048622 | 0.047184 | -0.045171 | 0.090838 | -0.055394 | 0.086171 | 22.403 | No |

**Table S503:** Household income → Height (7 SNPs, 0 at the stricter selection threshold)

| | | | | Exposure | | | | | | Outcome | | | | | | | |
|---|---|---|---|---|---|---|---|---|---|---|---|---|---|---|---|---|---|
| SNP | Chr | Position (bp) | EA/OA | $\hat{\gamma}_o$ | SE | $\hat{\gamma}_f$ | SE | $\hat{\gamma}_m$ | SE | $\hat{\beta}_o$ | SE | $\hat{\beta}_f$ | SE | $\hat{\beta}_m$ | SE | $F$ | Strict |
| rs142573105 | 3 | 178220374 | C/G | 0.111577 | 0.022461 | -0.128603 | 0.044028 | -0.101079 | 0.040274 | 0.039027 | 0.018846 | -0.041125 | 0.037018 | -0.032488 | 0.034378 | 24.677 | No |
| rs9371371 | 6 | 155625104 | G/A | 0.050696 | 0.010417 | -0.042846 | 0.020789 | -0.054484 | 0.018775 | 0.014606 | 0.008669 | 0.003582 | 0.017390 | -0.006636 | 0.015880 | 23.684 | No |
| rs61742642 | 14 | 76964655 | T/C | 0.086363 | 0.018765 | -0.091201 | 0.037429 | -0.067432 | 0.035543 | -0.009089 | 0.015873 | 0.016693 | 0.031723 | -0.009475 | 0.030216 | 21.182 | No |
| rs4015945 | 14 | 86692220 | G/C | 0.048786 | 0.010254 | -0.067778 | 0.019910 | -0.022387 | 0.017965 | 0.013855 | 0.008542 | -0.020433 | 0.016706 | -0.005026 | 0.015259 | 22.636 | No |
| rs10502367 | 18 | 8467834 | G/A | 0.130824 | 0.026930 | -0.176352 | 0.053593 | -0.072642 | 0.050093 | 0.030051 | 0.022854 | -0.088323 | 0.045179 | 0.019085 | 0.042522 | 23.599 | No |
| rs117612052 | 21 | 23063411 | T/C | -0.210438 | 0.045900 | 0.327702 | 0.088291 | 0.128895 | 0.082335 | 0.009178 | 0.038882 | 0.031877 | 0.074458 | -0.031246 | 0.069950 | 21.020 | No |
| rs62219060 | 21 | 37029265 | C/T | 0.206078 | 0.043539 | -0.100758 | 0.083199 | -0.294520 | 0.077659 | -0.055197 | 0.036804 | -0.051596 | 0.070496 | 0.192740 | 0.066171 | 22.403 | No |

**Table S504:** Household income → Hourly income (7 SNPs, 0 at the stricter selection threshold)

| | | | | Exposure | | | | | | Outcome | | | | | | | |
|---|---|---|---|---|---|---|---|---|---|---|---|---|---|---|---|---|---|
| SNP | Chr | Position (bp) | EA/OA | $\hat{\gamma}_o$ | SE | $\hat{\gamma}_f$ | SE | $\hat{\gamma}_m$ | SE | $\hat{\beta}_o$ | SE | $\hat{\beta}_f$ | SE | $\hat{\beta}_m$ | SE | $F$ | Strict |
| rs142573105 | 3 | 178220374 | C/G | 0.111577 | 0.022461 | -0.128603 | 0.044028 | -0.101079 | 0.040274 | 0.087645 | 0.027258 | -0.056525 | 0.050313 | -0.123686 | 0.045625 | 24.677 | No |
| rs9371371 | 6 | 155625104 | G/A | 0.050696 | 0.010417 | -0.042846 | 0.020789 | -0.054484 | 0.018775 | 0.029927 | 0.012814 | -0.002191 | 0.023946 | -0.052088 | 0.021302 | 23.684 | No |
| rs61742642 | 14 | 76964655 | T/C | 0.086363 | 0.018765 | -0.091201 | 0.037429 | -0.067432 | 0.035543 | 0.021738 | 0.023400 | -0.080534 | 0.043095 | 0.036153 | 0.040406 | 21.182 | No |
| rs4015945 | 14 | 86692220 | G/C | 0.048786 | 0.010254 | -0.067778 | 0.019910 | -0.022387 | 0.017965 | 0.004901 | 0.012654 | -0.016573 | 0.022975 | 0.012631 | 0.020434 | 22.636 | No |
| rs10502367 | 18 | 8467834 | G/A | 0.130824 | 0.026930 | -0.176352 | 0.053593 | -0.072642 | 0.050093 | 0.080706 | 0.033146 | -0.132556 | 0.062074 | 0.000068 | 0.056532 | 23.599 | No |
| rs117612052 | 21 | 23063411 | T/C | -0.210438 | 0.045900 | 0.327702 | 0.088291 | 0.128895 | 0.082335 | -0.144049 | 0.055910 | 0.191558 | 0.099599 | 0.120669 | 0.092519 | 21.020 | No |
| rs62219060 | 21 | 37029265 | C/T | 0.206078 | 0.043539 | -0.100758 | 0.083199 | -0.294520 | 0.077659 | 0.104188 | 0.054734 | -0.167869 | 0.097632 | -0.069519 | 0.089076 | 22.403 | No |

**Table S505:** Household income $\rightarrow$ Migraine (7 SNPs, 0 at the stricter selection threshold)

| | | | | Exposure | | | | | | Outcome | | | | | | | |
|---|---|---|---|---|---|---|---|---|---|---|---|---|---|---|---|---|---|
| SNP | Chr | Position (bp) | EA/OA | $\hat{\gamma}_o$ | SE | $\hat{\gamma}_f$ | SE | $\hat{\gamma}_m$ | SE | $\hat{\beta}_o$ | SE | $\hat{\beta}_f$ | SE | $\hat{\beta}_m$ | SE | $F$ | Strict |
| rs142573105 | 3 | 178220374 | C/G | 0.111577 | 0.022461 | -0.128603 | 0.044028 | -0.101079 | 0.040274 | -0.005551 | 0.007279 | 0.013586 | 0.014466 | -0.007724 | 0.013379 | 24.677 | No |
| rs9371371 | 6 | 155625104 | G/A | 0.050696 | 0.010417 | -0.042846 | 0.020789 | -0.054484 | 0.018775 | -0.004398 | 0.003413 | -0.002151 | 0.006875 | 0.010014 | 0.006222 | 23.684 | No |
| rs61742642 | 14 | 76964655 | T/C | 0.086363 | 0.018765 | -0.091201 | 0.037429 | -0.067432 | 0.035543 | 0.000275 | 0.006115 | -0.001809 | 0.012371 | 0.000299 | 0.011650 | 21.182 | No |
| rs4015945 | 14 | 86692220 | G/C | 0.048786 | 0.010254 | -0.067778 | 0.019910 | -0.022387 | 0.017965 | -0.007855 | 0.003371 | 0.005886 | 0.006614 | 0.007104 | 0.005975 | 22.636 | No |
| rs10502367 | 18 | 8467834 | G/A | 0.130824 | 0.026930 | -0.176352 | 0.053593 | -0.072642 | 0.050093 | 0.006432 | 0.008851 | -0.023471 | 0.017927 | 0.007936 | 0.016826 | 23.599 | No |
| rs117612052 | 21 | 23063411 | T/C | -0.210438 | 0.045900 | 0.327702 | 0.088291 | 0.128895 | 0.082335 | 0.010306 | 0.014904 | 0.003775 | 0.029186 | -0.020018 | 0.027254 | 21.020 | No |
| rs62219060 | 21 | 37029265 | C/T | 0.206078 | 0.043539 | -0.100758 | 0.083199 | -0.294520 | 0.077659 | 0.016046 | 0.014157 | -0.065056 | 0.027758 | 0.023863 | 0.025943 | 22.403 | No |

**Table S506:** Household income $\rightarrow$ Morningness (7 SNPs, 0 at the stricter selection threshold)

| | | | | Exposure | | | | | | Outcome | | | | | | | |
|---|---|---|---|---|---|---|---|---|---|---|---|---|---|---|---|---|---|
| SNP | Chr | Position (bp) | EA/OA | $\hat{\gamma}_o$ | SE | $\hat{\gamma}_f$ | SE | $\hat{\gamma}_m$ | SE | $\hat{\beta}_o$ | SE | $\hat{\beta}_f$ | SE | $\hat{\beta}_m$ | SE | $F$ | Strict |
| rs142573105 | 3 | 178220374 | C/G | 0.111577 | 0.022461 | -0.128603 | 0.044028 | -0.101079 | 0.040274 | 0.016231 | 0.022827 | 0.009149 | 0.045470 | -0.051998 | 0.042013 | 24.677 | No |
| rs9371371 | 6 | 155625104 | G/A | 0.050696 | 0.010417 | -0.042846 | 0.020789 | -0.054484 | 0.018775 | -0.008811 | 0.010719 | 0.032669 | 0.021664 | -0.022478 | 0.019605 | 23.684 | No |
| rs61742642 | 14 | 76964655 | T/C | 0.086363 | 0.018765 | -0.091201 | 0.037429 | -0.067432 | 0.035543 | 0.026472 | 0.019188 | -0.016935 | 0.038968 | -0.027304 | 0.036827 | 21.182 | No |
| rs4015945 | 14 | 86692220 | G/C | 0.048786 | 0.010254 | -0.067778 | 0.019910 | -0.022387 | 0.017965 | -0.013652 | 0.010569 | 0.001434 | 0.020809 | 0.030045 | 0.018830 | 22.636 | No |
| rs10502367 | 18 | 8467834 | G/A | 0.130824 | 0.026930 | -0.176352 | 0.053593 | -0.072642 | 0.050093 | 0.001485 | 0.027653 | -0.019442 | 0.055653 | 0.006973 | 0.052189 | 23.599 | No |
| rs117612052 | 21 | 23063411 | T/C | -0.210438 | 0.045900 | 0.327702 | 0.088291 | 0.128895 | 0.082335 | -0.078886 | 0.047036 | 0.084836 | 0.091624 | 0.060375 | 0.085487 | 21.020 | No |
| rs62219060 | 21 | 37029265 | C/T | 0.206078 | 0.043539 | -0.100758 | 0.083199 | -0.294520 | 0.077659 | 0.055804 | 0.044512 | 0.082054 | 0.086634 | -0.183529 | 0.080876 | 22.403 | No |

**Table S507:** Household income $\rightarrow$ Myopia (7 SNPs, 0 at the stricter selection threshold)

| | | | | Exposure | | | | | | Outcome | | | | | | | |
|---|---|---|---|---|---|---|---|---|---|---|---|---|---|---|---|---|---|
| SNP | Chr | Position (bp) | EA/OA | $\hat{\gamma}_o$ | SE | $\hat{\gamma}_f$ | SE | $\hat{\gamma}_m$ | SE | $\hat{\beta}_o$ | SE | $\hat{\beta}_f$ | SE | $\hat{\beta}_m$ | SE | $F$ | Strict |
| rs142573105 | 3 | 178220374 | C/G | 0.111577 | 0.022461 | -0.128603 | 0.044028 | -0.101079 | 0.040274 | 0.031168 | 0.016902 | -0.028191 | 0.030068 | -0.038851 | 0.026850 | 24.677 | No |
| rs9371371 | 6 | 155625104 | G/A | 0.050696 | 0.010417 | -0.042846 | 0.020789 | -0.054484 | 0.018775 | 0.001321 | 0.007954 | 0.011680 | 0.014133 | -0.015548 | 0.012574 | 23.684 | No |
| rs61742642 | 14 | 76964655 | T/C | 0.086363 | 0.018765 | -0.091201 | 0.037429 | -0.067432 | 0.035543 | -0.015242 | 0.014333 | -0.006575 | 0.025135 | 0.035779 | 0.023362 | 21.182 | No |
| rs4015945 | 14 | 86692220 | G/C | 0.048786 | 0.010254 | -0.067778 | 0.019910 | -0.022387 | 0.017965 | 0.001630 | 0.007809 | 0.001039 | 0.013534 | -0.001837 | 0.012054 | 22.636 | No |
| rs10502367 | 18 | 8467834 | G/A | 0.130824 | 0.026930 | -0.176352 | 0.053593 | -0.072642 | 0.050093 | -0.002784 | 0.020813 | 0.018336 | 0.036586 | 0.005666 | 0.034170 | 23.599 | No |
| rs117612052 | 21 | 23063411 | T/C | -0.210438 | 0.045900 | 0.327702 | 0.088291 | 0.128895 | 0.082335 | -0.059610 | 0.033994 | 0.040997 | 0.057766 | 0.089425 | 0.052032 | 21.020 | No |
| rs62219060 | 21 | 37029265 | C/T | 0.206078 | 0.043539 | -0.100758 | 0.083199 | -0.294520 | 0.077659 | 0.006659 | 0.033066 | -0.011503 | 0.058536 | 0.011247 | 0.054065 | 22.403 | No |

**Table S508:** Household income $\rightarrow$ Neuroticism (7 SNPs, 0 at the stricter selection threshold)

| | | | | Exposure | | | | | | Outcome | | | | | | | |
|---|---|---|---|---|---|---|---|---|---|---|---|---|---|---|---|---|---|
| SNP | Chr | Position (bp) | EA/OA | $\hat{\gamma}_o$ | SE | $\hat{\gamma}_f$ | SE | $\hat{\gamma}_m$ | SE | $\hat{\beta}_o$ | SE | $\hat{\beta}_f$ | SE | $\hat{\beta}_m$ | SE | $F$ | Strict |
| rs142573105 | 3 | 178220374 | C/G | 0.111577 | 0.022461 | -0.128603 | 0.044028 | -0.101079 | 0.040274 | -0.031613 | 0.025284 | -0.047475 | 0.049904 | 0.085531 | 0.045757 | 24.677 | No |
| rs9371371 | 6 | 155625104 | G/A | 0.050696 | 0.010417 | -0.042846 | 0.020789 | -0.054484 | 0.018775 | 0.006166 | 0.011823 | -0.016794 | 0.023878 | 0.011601 | 0.021532 | 23.684 | No |
| rs61742642 | 14 | 76964655 | T/C | 0.086363 | 0.018765 | -0.091201 | 0.037429 | -0.067432 | 0.035543 | 0.030200 | 0.021109 | -0.043578 | 0.042476 | -0.015980 | 0.040283 | 21.182 | No |
| rs4015945 | 14 | 86692220 | G/C | 0.048786 | 0.010254 | -0.067778 | 0.019910 | -0.022387 | 0.017965 | -0.000707 | 0.011658 | 0.020300 | 0.022629 | -0.020692 | 0.020406 | 22.636 | No |
| rs10502367 | 18 | 8467834 | G/A | 0.130824 | 0.026930 | -0.176352 | 0.053593 | -0.072642 | 0.050093 | -0.081737 | 0.030611 | 0.138887 | 0.061671 | 0.011991 | 0.057129 | 23.599 | No |
| rs117612052 | 21 | 23063411 | T/C | -0.210438 | 0.045900 | 0.327702 | 0.088291 | 0.128895 | 0.082335 | 0.056740 | 0.050982 | -0.050871 | 0.097642 | -0.075287 | 0.092271 | 21.020 | No |
| rs62219060 | 21 | 37029265 | C/T | 0.206078 | 0.043539 | -0.100758 | 0.083199 | -0.294520 | 0.077659 | 0.010058 | 0.048870 | 0.073813 | 0.094712 | -0.124905 | 0.087182 | 22.403 | No |

**Table S509:** Household income $\rightarrow$ Non-HDL cholesterol (7 SNPs, 0 at the stricter selection threshold)

| | | | | Exposure | | | | | | Outcome | | | | | | | |
|---|---|---|---|---|---|---|---|---|---|---|---|---|---|---|---|---|---|
| SNP | Chr | Position (bp) | EA/OA | $\hat{\gamma}_o$ | SE | $\hat{\gamma}_f$ | SE | $\hat{\gamma}_m$ | SE | $\hat{\beta}_o$ | SE | $\hat{\beta}_f$ | SE | $\hat{\beta}_m$ | SE | $F$ | Strict |
| rs142573105 | 3 | 178220374 | C/G | 0.111577 | 0.022461 | -0.128603 | 0.044028 | -0.101079 | 0.040274 | 0.005621 | 0.023208 | -0.032718 | 0.046501 | 0.012696 | 0.042960 | 24.677 | No |
| rs9371371 | 6 | 155625104 | G/A | 0.050696 | 0.010417 | -0.042846 | 0.020789 | -0.054484 | 0.018775 | -0.002433 | 0.010784 | 0.003381 | 0.021927 | -0.004263 | 0.019897 | 23.684 | No |
| rs61742642 | 14 | 76964655 | T/C | 0.086363 | 0.018765 | -0.091201 | 0.037429 | -0.067432 | 0.035543 | 0.036540 | 0.019354 | -0.010053 | 0.039413 | -0.059958 | 0.037243 | 21.182 | No |
| rs4015945 | 14 | 86692220 | G/C | 0.048786 | 0.010254 | -0.067778 | 0.019910 | -0.022387 | 0.017965 | -0.013882 | 0.010628 | 0.035485 | 0.021031 | -0.002990 | 0.019089 | 22.636 | No |
| rs10502367 | 18 | 8467834 | G/A | 0.130824 | 0.026930 | -0.176352 | 0.053593 | -0.072642 | 0.050093 | 0.001119 | 0.027979 | -0.008657 | 0.057282 | 0.006981 | 0.053452 | 23.599 | No |
| rs117612052 | 21 | 23063411 | T/C | -0.210438 | 0.045900 | 0.327702 | 0.088291 | 0.128895 | 0.082335 | -0.001945 | 0.047685 | 0.005264 | 0.092877 | 0.007970 | 0.086993 | 21.020 | No |
| rs62219060 | 21 | 37029265 | C/T | 0.206078 | 0.043539 | -0.100758 | 0.083199 | -0.294520 | 0.077659 | -0.059090 | 0.045583 | 0.042940 | 0.088144 | 0.113785 | 0.082899 | 22.403 | No |

**Table S510:** Household income $\rightarrow$ Number of children (7 SNPs, 0 at the stricter selection threshold)

| | | | | Exposure | | | | | | Outcome | | | | | | | |
|---|---|---|---|---|---|---|---|---|---|---|---|---|---|---|---|---|---|
| SNP | Chr | Position (bp) | EA/OA | $\hat{\gamma}_o$ | SE | $\hat{\gamma}_f$ | SE | $\hat{\gamma}_m$ | SE | $\hat{\beta}_o$ | SE | $\hat{\beta}_f$ | SE | $\hat{\beta}_m$ | SE | $F$ | Strict |
| rs142573105 | 3 | 178220374 | C/G | 0.111577 | 0.022461 | -0.128603 | 0.044028 | -0.101079 | 0.040274 | 0.028857 | 0.022618 | -0.004792 | 0.045065 | -0.037388 | 0.041662 | 24.677 | No |
| rs9371371 | 6 | 155625104 | G/A | 0.050696 | 0.010417 | -0.042846 | 0.020789 | -0.054484 | 0.018775 | 0.022627 | 0.010608 | -0.014076 | 0.021470 | -0.030284 | 0.019433 | 23.684 | No |
| rs61742642 | 14 | 76964655 | T/C | 0.086363 | 0.018765 | -0.091201 | 0.037429 | -0.067432 | 0.035543 | 0.018459 | 0.019008 | -0.047757 | 0.038672 | 0.003335 | 0.036542 | 21.182 | No |
| rs4015945 | 14 | 86692220 | G/C | 0.048786 | 0.010254 | -0.067778 | 0.019910 | -0.022387 | 0.017965 | 0.010247 | 0.010460 | -0.024158 | 0.020621 | 0.003893 | 0.018663 | 22.636 | No |
| rs10502367 | 18 | 8467834 | G/A | 0.130824 | 0.026930 | -0.176352 | 0.053593 | -0.072642 | 0.050093 | 0.015093 | 0.027404 | -0.037607 | 0.055147 | 0.021607 | 0.051709 | 23.599 | No |
| rs117612052 | 21 | 23063411 | T/C | -0.210438 | 0.045900 | 0.327702 | 0.088291 | 0.128895 | 0.082335 | -0.025924 | 0.046568 | -0.029559 | 0.090760 | 0.085559 | 0.084685 | 21.020 | No |
| rs62219060 | 21 | 37029265 | C/T | 0.206078 | 0.043539 | -0.100758 | 0.083199 | -0.294520 | 0.077659 | -0.014348 | 0.044236 | -0.048925 | 0.085934 | 0.056347 | 0.080184 | 22.403 | No |

**Table S511:** Household income → Self-rated health (7 SNPs, 0 at the stricter selection threshold)

| | | | | Exposure | | | | | | Outcome | | | | | | | |
|---|---|---|---|---|---|---|---|---|---|---|---|---|---|---|---|---|---|
| SNP | Chr | Position (bp) | EA/OA | $\hat{\gamma}_o$ | SE | $\hat{\gamma}_f$ | SE | $\hat{\gamma}_m$ | SE | $\hat{\beta}_o$ | SE | $\hat{\beta}_f$ | SE | $\hat{\beta}_m$ | SE | $F$ | Strict |
| rs142573105 | 3 | 178220374 | C/G | 0.111577 | 0.022461 | -0.128603 | 0.044028 | -0.101079 | 0.040274 | 0.005245 | 0.022722 | -0.020253 | 0.045249 | 0.008875 | 0.041840 | 24.677 | No |
| rs9371371 | 6 | 155625104 | G/A | 0.050696 | 0.010417 | -0.042846 | 0.020789 | -0.054484 | 0.018775 | 0.003684 | 0.010640 | 0.020984 | 0.021535 | -0.027759 | 0.019509 | 23.684 | No |
| rs61742642 | 14 | 76964655 | T/C | 0.086363 | 0.018765 | -0.091201 | 0.037429 | -0.067432 | 0.035543 | 0.006206 | 0.019112 | 0.044245 | 0.038771 | -0.053344 | 0.036664 | 21.182 | No |
| rs4015945 | 14 | 86692220 | G/C | 0.048786 | 0.010254 | -0.067778 | 0.019910 | -0.022387 | 0.017965 | 0.013035 | 0.010494 | -0.021911 | 0.020669 | 0.003125 | 0.018714 | 22.636 | No |
| rs10502367 | 18 | 8467834 | G/A | 0.130824 | 0.026930 | -0.176352 | 0.053593 | -0.072642 | 0.050093 | 0.026136 | 0.027566 | -0.113245 | 0.055330 | 0.045587 | 0.051870 | 23.599 | No |
| rs117612052 | 21 | 23063411 | T/C | -0.210438 | 0.045900 | 0.327702 | 0.088291 | 0.128895 | 0.082335 | -0.078752 | 0.046761 | 0.232653 | 0.090990 | -0.044774 | 0.084944 | 21.020 | No |
| rs62219060 | 21 | 37029265 | C/T | 0.206078 | 0.043539 | -0.100758 | 0.083199 | -0.294520 | 0.077659 | 0.066602 | 0.044263 | -0.125188 | 0.086408 | -0.006236 | 0.080663 | 22.403 | No |

**Table S512:** Household income → Subjective well-being (7 SNPs, 0 at the stricter selection threshold)

| | | | | Exposure | | | | | | Outcome | | | | | | | |
|---|---|---|---|---|---|---|---|---|---|---|---|---|---|---|---|---|---|
| SNP | Chr | Position (bp) | EA/OA | $\hat{\gamma}_o$ | SE | $\hat{\gamma}_f$ | SE | $\hat{\gamma}_m$ | SE | $\hat{\beta}_o$ | SE | $\hat{\beta}_f$ | SE | $\hat{\beta}_m$ | SE | $F$ | Strict |
| rs142573105 | 3 | 178220374 | C/G | 0.111577 | 0.022461 | -0.128603 | 0.044028 | -0.101079 | 0.040274 | 0.027412 | 0.035983 | -0.056902 | 0.071953 | 0.041630 | 0.067228 | 24.677 | No |
| rs9371371 | 6 | 155625104 | G/A | 0.050696 | 0.010417 | -0.042846 | 0.020789 | -0.054484 | 0.018775 | 0.011214 | 0.017181 | -0.004957 | 0.034085 | -0.031926 | 0.031274 | 23.684 | No |
| rs61742642 | 14 | 76964655 | T/C | 0.086363 | 0.018765 | -0.091201 | 0.037429 | -0.067432 | 0.035543 | 0.019431 | 0.030493 | 0.010710 | 0.061745 | -0.055113 | 0.057968 | 21.182 | No |
| rs4015945 | 14 | 86692220 | G/C | 0.048786 | 0.010254 | -0.067778 | 0.019910 | -0.022387 | 0.017965 | 0.023423 | 0.016912 | -0.013594 | 0.032679 | -0.027016 | 0.029910 | 22.636 | No |
| rs10502367 | 18 | 8467834 | G/A | 0.130824 | 0.026930 | -0.176352 | 0.053593 | -0.072642 | 0.050093 | 0.012129 | 0.045695 | -0.017695 | 0.089949 | 0.003595 | 0.085425 | 23.599 | No |
| rs117612052 | 21 | 23063411 | T/C | -0.210438 | 0.045900 | 0.327702 | 0.088291 | 0.128895 | 0.082335 | -0.057188 | 0.076955 | 0.287737 | 0.155643 | -0.113878 | 0.139748 | 21.020 | No |
| rs62219060 | 21 | 37029265 | C/T | 0.206078 | 0.043539 | -0.100758 | 0.083199 | -0.294520 | 0.077659 | 0.077469 | 0.070507 | -0.121101 | 0.142240 | 0.013793 | 0.134536 | 22.403 | No |

**Table S513:** Household income → Systolic blood pressure (7 SNPs, 0 at the stricter selection threshold)

| | | | | Exposure | | | | | | Outcome | | | | | | | |
|---|---|---|---|---|---|---|---|---|---|---|---|---|---|---|---|---|---|
| SNP | Chr | Position (bp) | EA/OA | $\hat{\gamma}_o$ | SE | $\hat{\gamma}_f$ | SE | $\hat{\gamma}_m$ | SE | $\hat{\beta}_o$ | SE | $\hat{\beta}_f$ | SE | $\hat{\beta}_m$ | SE | $F$ | Strict |
| rs142573105 | 3 | 178220374 | C/G | 0.111577 | 0.022461 | -0.128603 | 0.044028 | -0.101079 | 0.040274 | -0.000166 | 0.022759 | 0.036751 | 0.045616 | -0.042280 | 0.042052 | 24.677 | No |
| rs9371371 | 6 | 155625104 | G/A | 0.050696 | 0.010417 | -0.042846 | 0.020789 | -0.054484 | 0.018775 | 0.007005 | 0.010611 | -0.013853 | 0.021639 | 0.009577 | 0.019631 | 23.684 | No |
| rs61742642 | 14 | 76964655 | T/C | 0.086363 | 0.018765 | -0.091201 | 0.037429 | -0.067432 | 0.035543 | 0.018964 | 0.019105 | -0.032290 | 0.038962 | 0.004910 | 0.036861 | 21.182 | No |
| rs4015945 | 14 | 86692220 | G/C | 0.048786 | 0.010254 | -0.067778 | 0.019910 | -0.022387 | 0.017965 | -0.006193 | 0.010452 | -0.000335 | 0.020763 | 0.005927 | 0.018825 | 22.636 | No |
| rs10502367 | 18 | 8467834 | G/A | 0.130824 | 0.026930 | -0.176352 | 0.053593 | -0.072642 | 0.050093 | 0.000225 | 0.027520 | 0.036651 | 0.055865 | -0.028852 | 0.052570 | 23.599 | No |
| rs117612052 | 21 | 23063411 | T/C | -0.210438 | 0.045900 | 0.327702 | 0.088291 | 0.128895 | 0.082335 | -0.032913 | 0.047145 | 0.057726 | 0.091355 | 0.002992 | 0.085525 | 21.020 | No |
| rs62219060 | 21 | 37029265 | C/T | 0.206078 | 0.043539 | -0.100758 | 0.083199 | -0.294520 | 0.077659 | -0.007543 | 0.044396 | 0.003548 | 0.086316 | 0.024315 | 0.080742 | 22.403 | No |

### Migraine

**Table S514:** Migraine $\rightarrow$ Age at first birth (12 SNPs, 0 at the stricter selection threshold)

| | | | | Exposure | | | | | | Outcome | | | | | | | |
|---|---|---|---|---|---|---|---|---|---|---|---|---|---|---|---|---|---|
| SNP | Chr | Position (bp) | EA/OA | $\hat{\gamma}_o$ | SE | $\hat{\gamma}_f$ | SE | $\hat{\gamma}_m$ | SE | $\hat{\beta}_o$ | SE | $\hat{\beta}_f$ | SE | $\hat{\beta}_m$ | SE | $F$ | Strict |
| rs17445317 | 2 | 32985309 | A/G | -0.064754 | 0.013747 | 0.081157 | 0.026258 | 0.054033 | 0.024507 | 0.008664 | 0.063793 | -0.128140 | 0.127071 | 0.132471 | 0.116424 | 22.188 | No |
| rs13098440 | 3 | 170539535 | T/G | -0.020117 | 0.004317 | 0.019367 | 0.008645 | 0.017114 | 0.007931 | 0.003890 | 0.020950 | -0.034980 | 0.044166 | 0.027479 | 0.040604 | 21.715 | No |
| rs62313361 | 4 | 73650740 | T/C | -0.020532 | 0.004326 | 0.022096 | 0.008796 | 0.011808 | 0.008145 | 0.002482 | 0.020660 | 0.075744 | 0.044151 | -0.064449 | 0.041096 | 22.526 | No |
| rs9492195 | 6 | 129337036 | G/A | -0.016874 | 0.003515 | 0.021435 | 0.007109 | 0.011442 | 0.006620 | 0.010168 | 0.016725 | -0.022620 | 0.035892 | 0.022020 | 0.033471 | 23.045 | No |
| rs117393687 | 11 | 114581118 | G/A | -0.054465 | 0.011801 | 0.047591 | 0.023312 | 0.059974 | 0.021189 | -0.031980 | 0.055567 | -0.052572 | 0.122714 | 0.134554 | 0.114125 | 21.301 | No |
| rs872087 | 12 | 63394100 | T/A | -0.018055 | 0.003626 | 0.024798 | 0.007163 | 0.008989 | 0.006519 | -0.003479 | 0.017392 | 0.005085 | 0.036373 | -0.005900 | 0.032860 | 24.794 | No |
| rs71427514 | 13 | 91932947 | G/A | -0.048081 | 0.010091 | 0.040443 | 0.019912 | 0.049607 | 0.018802 | 0.047026 | 0.047720 | -0.104195 | 0.101325 | -0.011710 | 0.097227 | 22.703 | No |
| rs80294091 | 16 | 52456796 | G/C | -0.050219 | 0.010829 | 0.050196 | 0.021760 | 0.040477 | 0.020447 | -0.026588 | 0.051679 | -0.075242 | 0.110773 | 0.128985 | 0.102628 | 21.506 | No |
| rs9912591 | 17 | 13935941 | C/T | -0.019064 | 0.003912 | 0.021962 | 0.007932 | 0.015448 | 0.007275 | -0.004558 | 0.018827 | -0.029767 | 0.040062 | 0.046127 | 0.036754 | 23.748 | No |
| rs4968915 | 17 | 66660349 | A/G | 0.016861 | 0.003656 | -0.020723 | 0.007411 | -0.013633 | 0.006761 | -0.012991 | 0.017726 | -0.015230 | 0.037108 | 0.031845 | 0.034089 | 21.269 | No |
| rs77785229 | 18 | 44010734 | T/G | -0.050548 | 0.010396 | 0.084925 | 0.021511 | 0.020669 | 0.020400 | 0.054585 | 0.048685 | -0.092807 | 0.109358 | 0.020027 | 0.104643 | 23.642 | No |
| rs4801181 | 19 | 57193607 | G/C | 0.023202 | 0.004855 | -0.031991 | 0.009937 | -0.012474 | 0.009152 | -0.007186 | 0.023298 | -0.028791 | 0.048569 | 0.051143 | 0.044934 | 22.839 | No |

**Table S515:** Migraine $\rightarrow$ Age at menarche (12 SNPs, 0 at the stricter selection threshold)

| | | | | Exposure | | | | | | Outcome | | | | | | | |
|---|---|---|---|---|---|---|---|---|---|---|---|---|---|---|---|---|---|
| SNP | Chr | Position (bp) | EA/OA | $\hat{\gamma}_o$ | SE | $\hat{\gamma}_f$ | SE | $\hat{\gamma}_m$ | SE | $\hat{\beta}_o$ | SE | $\hat{\beta}_f$ | SE | $\hat{\beta}_m$ | SE | $F$ | Strict |
| rs17445317 | 2 | 32985309 | A/G | -0.064754 | 0.013747 | 0.081157 | 0.026258 | 0.054033 | 0.024507 | 0.024215 | 0.055755 | -0.024171 | 0.107282 | -0.082601 | 0.099820 | 22.188 | No |
| rs13098440 | 3 | 170539535 | T/G | -0.020117 | 0.004317 | 0.019367 | 0.008645 | 0.017114 | 0.007931 | -0.033796 | 0.017917 | 0.034422 | 0.035793 | 0.021075 | 0.032474 | 21.715 | No |
| rs62313361 | 4 | 73650740 | T/C | -0.020532 | 0.004326 | 0.022096 | 0.008796 | 0.011808 | 0.008145 | -0.037699 | 0.017768 | 0.105729 | 0.035986 | -0.033565 | 0.033105 | 22.526 | No |
| rs9492195 | 6 | 129337036 | G/A | -0.016874 | 0.003515 | 0.021435 | 0.007109 | 0.011442 | 0.006620 | -0.022836 | 0.014444 | -0.004342 | 0.029335 | 0.033347 | 0.027238 | 23.045 | No |
| rs117393687 | 11 | 114581118 | G/A | -0.054465 | 0.011801 | 0.047591 | 0.023312 | 0.059974 | 0.021189 | -0.075758 | 0.047525 | 0.135527 | 0.096257 | 0.025430 | 0.089562 | 21.301 | No |
| rs872087 | 12 | 63394100 | T/A | -0.018055 | 0.003626 | 0.024798 | 0.007163 | 0.008989 | 0.006519 | 0.007741 | 0.014881 | -0.006961 | 0.029330 | -0.004219 | 0.026300 | 24.794 | No |
| rs71427514 | 13 | 91932947 | G/A | -0.048081 | 0.010091 | 0.040443 | 0.019912 | 0.049607 | 0.018802 | -0.029737 | 0.040911 | 0.037234 | 0.080812 | 0.021534 | 0.076519 | 22.703 | No |
| rs80294091 | 16 | 52456796 | G/C | -0.050219 | 0.010829 | 0.050196 | 0.021760 | 0.040477 | 0.020447 | -0.032732 | 0.044277 | 0.039348 | 0.089563 | 0.022769 | 0.083423 | 21.506 | No |
| rs9912591 | 17 | 13935941 | C/T | -0.019064 | 0.003912 | 0.021962 | 0.007932 | 0.015448 | 0.007275 | -0.016019 | 0.016173 | 0.007938 | 0.032605 | 0.011576 | 0.029648 | 23.748 | No |
| rs4968915 | 17 | 66660349 | A/G | 0.016861 | 0.003656 | -0.020723 | 0.007411 | -0.013633 | 0.006761 | -0.011090 | 0.015135 | 0.016204 | 0.030078 | 0.005763 | 0.027346 | 21.269 | No |
| rs77785229 | 18 | 44010734 | T/G | -0.050548 | 0.010396 | 0.084925 | 0.021511 | 0.020669 | 0.020400 | -0.016250 | 0.042360 | 0.038542 | 0.089066 | -0.024387 | 0.085077 | 23.642 | No |
| rs4801181 | 19 | 57193607 | G/C | 0.023202 | 0.004855 | -0.031991 | 0.009937 | -0.012474 | 0.009152 | -0.014779 | 0.019980 | 0.063387 | 0.040229 | -0.050590 | 0.037114 | 22.839 | No |

**Table S516:** Migraine $\rightarrow$ Asthma (12 SNPs, 0 at the stricter selection threshold)

| | | | | Exposure | | | | | | Outcome | | | | | | | |
|---|---|---|---|---|---|---|---|---|---|---|---|---|---|---|---|---|---|
| SNP | Chr | Position (bp) | EA/OA | $\hat{\gamma}_o$ | SE | $\hat{\gamma}_f$ | SE | $\hat{\gamma}_m$ | SE | $\hat{\beta}_o$ | SE | $\hat{\beta}_f$ | SE | $\hat{\beta}_m$ | SE | $F$ | Strict |
| rs17445317 | 2 | 32985309 | A/G | -0.064754 | 0.013747 | 0.081157 | 0.026258 | 0.054033 | 0.024507 | -0.001088 | 0.015940 | -0.001926 | 0.030301 | 0.008385 | 0.028471 | 22.188 | No |
| rs13098440 | 3 | 170539535 | T/G | -0.020117 | 0.004317 | 0.019367 | 0.008645 | 0.017114 | 0.007931 | 0.000639 | 0.005030 | 0.003879 | 0.010055 | 0.000213 | 0.009220 | 21.715 | No |
| rs62313361 | 4 | 73650740 | T/C | -0.020532 | 0.004326 | 0.022096 | 0.008796 | 0.011808 | 0.008145 | -0.001844 | 0.005044 | -0.001500 | 0.010269 | 0.008350 | 0.009512 | 22.526 | No |
| rs9492195 | 6 | 129337036 | G/A | -0.016874 | 0.003515 | 0.021435 | 0.007109 | 0.011442 | 0.006620 | -0.004289 | 0.004094 | 0.004633 | 0.008260 | -0.001237 | 0.007701 | 23.045 | No |
| rs117393687 | 11 | 114581118 | G/A | -0.054465 | 0.011801 | 0.047591 | 0.023312 | 0.059974 | 0.021189 | -0.026085 | 0.013700 | -0.017614 | 0.027110 | 0.067098 | 0.024734 | 21.301 | No |
| rs872087 | 12 | 63394100 | T/A | -0.018055 | 0.003626 | 0.024798 | 0.007163 | 0.008989 | 0.006519 | -0.002473 | 0.004215 | 0.007873 | 0.008353 | 0.000804 | 0.007597 | 24.794 | No |
| rs71427514 | 13 | 91932947 | G/A | -0.048081 | 0.010091 | 0.040443 | 0.019912 | 0.049607 | 0.018802 | 0.002398 | 0.011729 | 0.031279 | 0.023162 | -0.036350 | 0.021902 | 22.703 | No |
| rs80294091 | 16 | 52456796 | G/C | -0.050219 | 0.010829 | 0.050196 | 0.021760 | 0.040477 | 0.020447 | -0.009178 | 0.012636 | 0.024072 | 0.025325 | -0.006728 | 0.023708 | 21.506 | No |
| rs9912591 | 17 | 13935941 | C/T | -0.019064 | 0.003912 | 0.021962 | 0.007932 | 0.015448 | 0.007275 | 0.001222 | 0.004552 | -0.008376 | 0.009231 | 0.005893 | 0.008454 | 23.748 | No |
| rs4968915 | 17 | 66660349 | A/G | 0.016861 | 0.003656 | -0.020723 | 0.007411 | -0.013633 | 0.006761 | -0.001150 | 0.004264 | -0.008258 | 0.008652 | 0.009744 | 0.007885 | 21.269 | No |
| rs77785229 | 18 | 44010734 | T/G | -0.050548 | 0.010396 | 0.084925 | 0.021511 | 0.020669 | 0.020400 | 0.014130 | 0.012087 | -0.058261 | 0.025166 | 0.024983 | 0.023835 | 23.642 | No |
| rs4801181 | 19 | 57193607 | G/C | 0.023202 | 0.004855 | -0.031991 | 0.009937 | -0.012474 | 0.009152 | 0.002434 | 0.005653 | 0.000697 | 0.011552 | -0.004515 | 0.010631 | 22.839 | No |

**Table S517:** Migraine $\rightarrow$ BMI (12 SNPs, 0 at the stricter selection threshold)

| | | | | Exposure | | | | | | Outcome | | | | | | | |
|---|---|---|---|---|---|---|---|---|---|---|---|---|---|---|---|---|---|
| SNP | Chr | Position (bp) | EA/OA | $\hat{\gamma}_o$ | SE | $\hat{\gamma}_f$ | SE | $\hat{\gamma}_m$ | SE | $\hat{\beta}_o$ | SE | $\hat{\beta}_f$ | SE | $\hat{\beta}_m$ | SE | $F$ | Strict |
| rs17445317 | 2 | 32985309 | A/G | -0.064754 | 0.013747 | 0.081157 | 0.026258 | 0.054033 | 0.024507 | 0.007480 | 0.041241 | -0.014086 | 0.079102 | 0.030868 | 0.074264 | 22.188 | No |
| rs13098440 | 3 | 170539535 | T/G | -0.020117 | 0.004317 | 0.019367 | 0.008645 | 0.017114 | 0.007931 | 0.032109 | 0.012993 | -0.008059 | 0.026255 | -0.023124 | 0.024135 | 21.715 | No |
| rs62313361 | 4 | 73650740 | T/C | -0.020532 | 0.004326 | 0.022096 | 0.008796 | 0.011808 | 0.008145 | -0.005403 | 0.013106 | -0.025160 | 0.026795 | 0.047443 | 0.024854 | 22.526 | No |
| rs9492195 | 6 | 129337036 | G/A | -0.016874 | 0.003515 | 0.021435 | 0.007109 | 0.011442 | 0.006620 | -0.008847 | 0.010632 | 0.005658 | 0.021600 | 0.001582 | 0.020180 | 23.045 | No |
| rs117393687 | 11 | 114581118 | G/A | -0.054465 | 0.011801 | 0.047591 | 0.023312 | 0.059974 | 0.021189 | -0.003944 | 0.035741 | 0.009591 | 0.071243 | -0.012526 | 0.065197 | 21.301 | No |
| rs872087 | 12 | 63394100 | T/A | -0.018055 | 0.003626 | 0.024798 | 0.007163 | 0.008989 | 0.006519 | -0.018832 | 0.010862 | 0.040652 | 0.021763 | -0.007845 | 0.019853 | 24.794 | No |
| rs71427514 | 13 | 91932947 | G/A | -0.048081 | 0.010091 | 0.040443 | 0.019912 | 0.049607 | 0.018802 | -0.018436 | 0.030525 | 0.094774 | 0.060318 | -0.077135 | 0.057253 | 22.703 | No |
| rs80294091 | 16 | 52456796 | G/C | -0.050219 | 0.010829 | 0.050196 | 0.021760 | 0.040477 | 0.020447 | 0.034531 | 0.032798 | -0.097728 | 0.066183 | 0.013030 | 0.061959 | 21.506 | No |
| rs9912591 | 17 | 13935941 | C/T | -0.019064 | 0.003912 | 0.021962 | 0.007932 | 0.015448 | 0.007275 | 0.003464 | 0.011760 | -0.022132 | 0.024123 | 0.011440 | 0.022142 | 23.748 | No |
| rs4968915 | 17 | 66660349 | A/G | 0.016861 | 0.003656 | -0.020723 | 0.007411 | -0.013633 | 0.006761 | -0.013009 | 0.010986 | 0.019510 | 0.022535 | 0.005049 | 0.020623 | 21.269 | No |
| rs77785229 | 18 | 44010734 | T/G | -0.050548 | 0.010396 | 0.084925 | 0.021511 | 0.020669 | 0.020400 | -0.022945 | 0.031430 | -0.045862 | 0.065842 | 0.080659 | 0.062252 | 23.642 | No |
| rs4801181 | 19 | 57193607 | G/C | 0.023202 | 0.004855 | -0.031991 | 0.009937 | -0.012474 | 0.009152 | 0.018106 | 0.014638 | -0.075187 | 0.030183 | 0.039066 | 0.027857 | 22.839 | No |

**Table S518:** Migraine $\rightarrow$ Cigarettes per day (12 SNPs, 0 at the stricter selection threshold)

| | | | | Exposure | | | | | | Outcome | | | | | | | |
|---|---|---|---|---|---|---|---|---|---|---|---|---|---|---|---|---|---|
| SNP | Chr | Position (bp) | EA/OA | $\hat{\gamma}_o$ | SE | $\hat{\gamma}_f$ | SE | $\hat{\gamma}_m$ | SE | $\hat{\beta}_o$ | SE | $\hat{\beta}_f$ | SE | $\hat{\beta}_m$ | SE | $F$ | Strict |
| rs17445317 | 2 | 32985309 | A/G | -0.064754 | 0.013747 | 0.081157 | 0.026258 | 0.054033 | 0.024507 | 0.060287 | 0.080698 | 0.023847 | 0.151530 | -0.170551 | 0.148238 | 22.188 | No |
| rs13098440 | 3 | 170539535 | T/G | -0.020117 | 0.004317 | 0.019367 | 0.008645 | 0.017114 | 0.007931 | -0.028244 | 0.024725 | -0.003473 | 0.052538 | 0.059379 | 0.048328 | 21.715 | No |
| rs62313361 | 4 | 73650740 | T/C | -0.020532 | 0.004326 | 0.022096 | 0.008796 | 0.011808 | 0.008145 | 0.004518 | 0.024109 | -0.038724 | 0.052677 | 0.033584 | 0.048628 | 22.526 | No |
| rs9492195 | 6 | 129337036 | G/A | -0.016874 | 0.003515 | 0.021435 | 0.007109 | 0.011442 | 0.006620 | 0.012658 | 0.019655 | -0.024384 | 0.042240 | -0.004584 | 0.039656 | 23.045 | No |
| rs117393687 | 11 | 114581118 | G/A | -0.054465 | 0.011801 | 0.047591 | 0.023312 | 0.059974 | 0.021189 | 0.005670 | 0.063640 | -0.082362 | 0.133132 | 0.048918 | 0.119608 | 21.301 | No |
| rs872087 | 12 | 63394100 | T/A | -0.018055 | 0.003626 | 0.024798 | 0.007163 | 0.008989 | 0.006519 | -0.036345 | 0.020410 | 0.057971 | 0.042557 | 0.028622 | 0.039043 | 24.794 | No |
| rs71427514 | 13 | 91932947 | G/A | -0.048081 | 0.010091 | 0.040443 | 0.019912 | 0.049607 | 0.018802 | 0.015932 | 0.056776 | -0.013502 | 0.114210 | -0.002077 | 0.107707 | 22.703 | No |
| rs80294091 | 16 | 52456796 | G/C | -0.050219 | 0.010829 | 0.050196 | 0.021760 | 0.040477 | 0.020447 | -0.045130 | 0.061472 | 0.089531 | 0.128433 | 0.005757 | 0.123211 | 21.506 | No |
| rs9912591 | 17 | 13935941 | C/T | -0.019064 | 0.003912 | 0.021962 | 0.007932 | 0.015448 | 0.007275 | -0.010912 | 0.022101 | 0.014363 | 0.047726 | 0.009242 | 0.044103 | 23.748 | No |
| rs4968915 | 17 | 66660349 | A/G | 0.016861 | 0.003656 | -0.020723 | 0.007411 | -0.013633 | 0.006761 | -0.027229 | 0.020609 | 0.038777 | 0.044520 | 0.018334 | 0.040713 | 21.269 | No |
| rs77785229 | 18 | 44010734 | T/G | -0.050548 | 0.010396 | 0.084925 | 0.021511 | 0.020669 | 0.020400 | 0.051468 | 0.056436 | -0.112934 | 0.126500 | 0.011337 | 0.121005 | 23.642 | No |
| rs4801181 | 19 | 57193607 | G/C | 0.023202 | 0.004855 | -0.031991 | 0.009937 | -0.012474 | 0.009152 | -0.019659 | 0.026860 | -0.020719 | 0.057485 | 0.040562 | 0.052995 | 22.839 | No |

**Table S519:** Migraine $\rightarrow$ Cognitive performance (12 SNPs, 0 at the stricter selection threshold)

| | | | | Exposure | | | | | | Outcome | | | | | | | |
|---|---|---|---|---|---|---|---|---|---|---|---|---|---|---|---|---|---|
| SNP | Chr | Position (bp) | EA/OA | $\hat{\gamma}_o$ | SE | $\hat{\gamma}_f$ | SE | $\hat{\gamma}_m$ | SE | $\hat{\beta}_o$ | SE | $\hat{\beta}_f$ | SE | $\hat{\beta}_m$ | SE | $F$ | Strict |
| rs17445317 | 2 | 32985309 | A/G | -0.064754 | 0.013747 | 0.081157 | 0.026258 | 0.054033 | 0.024507 | -0.002867 | 0.064343 | -0.133366 | 0.128800 | 0.168928 | 0.118636 | 22.188 | No |
| rs13098440 | 3 | 170539535 | T/G | -0.020117 | 0.004317 | 0.019367 | 0.008645 | 0.017114 | 0.007931 | -0.000030 | 0.021299 | -0.013635 | 0.041630 | -0.002463 | 0.038145 | 21.715 | No |
| rs62313361 | 4 | 73650740 | T/C | -0.020532 | 0.004326 | 0.022096 | 0.008796 | 0.011808 | 0.008145 | 0.040238 | 0.021225 | -0.017840 | 0.042730 | -0.061575 | 0.040110 | 22.526 | No |
| rs9492195 | 6 | 129337036 | G/A | -0.016874 | 0.003515 | 0.021435 | 0.007109 | 0.011442 | 0.006620 | -0.008318 | 0.017171 | -0.040092 | 0.033812 | 0.063316 | 0.031784 | 23.045 | No |
| rs117393687 | 11 | 114581118 | G/A | -0.054465 | 0.011801 | 0.047591 | 0.023312 | 0.059974 | 0.021189 | -0.079276 | 0.059197 | 0.072184 | 0.111698 | 0.116436 | 0.097309 | 21.301 | No |
| rs872087 | 12 | 63394100 | T/A | -0.018055 | 0.003626 | 0.024798 | 0.007163 | 0.008989 | 0.006519 | 0.000675 | 0.017452 | -0.046509 | 0.034370 | 0.039504 | 0.031502 | 24.794 | No |
| rs71427514 | 13 | 91932947 | G/A | -0.048081 | 0.010091 | 0.040443 | 0.019912 | 0.049607 | 0.018802 | -0.090489 | 0.049603 | 0.038944 | 0.093431 | 0.178346 | 0.088068 | 22.703 | No |
| rs80294091 | 16 | 52456796 | G/C | -0.050219 | 0.010829 | 0.050196 | 0.021760 | 0.040477 | 0.020447 | 0.050299 | 0.052530 | -0.045156 | 0.105322 | -0.031137 | 0.101545 | 21.506 | No |
| rs9912591 | 17 | 13935941 | C/T | -0.019064 | 0.003912 | 0.021962 | 0.007932 | 0.015448 | 0.007275 | -0.021787 | 0.018998 | 0.006278 | 0.038227 | 0.038152 | 0.035396 | 23.748 | No |
| rs4968915 | 17 | 66660349 | A/G | 0.016861 | 0.003656 | -0.020723 | 0.007411 | -0.013633 | 0.006761 | 0.017777 | 0.017752 | 0.037682 | 0.035659 | -0.069358 | 0.033162 | 21.269 | No |
| rs77785229 | 18 | 44010734 | T/G | -0.050548 | 0.010396 | 0.084925 | 0.021511 | 0.020669 | 0.020400 | -0.039064 | 0.050296 | 0.230409 | 0.106443 | -0.146823 | 0.103517 | 23.642 | No |
| rs4801181 | 19 | 57193607 | G/C | 0.023202 | 0.004855 | -0.031991 | 0.009937 | -0.012474 | 0.009152 | 0.011130 | 0.023968 | -0.019601 | 0.047981 | 0.007764 | 0.043919 | 22.839 | No |

**Table S520:** Migraine → Depressive symptoms (12 SNPs, 0 at the stricter selection threshold)

| | | | | Exposure | | | | | | Outcome | | | | | | | |
|---|---|---|---|---|---|---|---|---|---|---|---|---|---|---|---|---|---|
| SNP | Chr | Position (bp) | EA/OA | $\hat{\gamma}_o$ | SE | $\hat{\gamma}_f$ | SE | $\hat{\gamma}_m$ | SE | $\hat{\beta}_o$ | SE | $\hat{\beta}_f$ | SE | $\hat{\beta}_m$ | SE | $F$ | Strict |
| rs17445317 | 2 | 32985309 | A/G | -0.064754 | 0.013747 | 0.081157 | 0.026258 | 0.054033 | 0.024507 | -0.056552 | 0.044449 | 0.052173 | 0.084475 | 0.047040 | 0.079081 | 22.188 | No |
| rs13098440 | 3 | 170539535 | T/G | -0.020117 | 0.004317 | 0.019367 | 0.008645 | 0.017114 | 0.007931 | -0.016300 | 0.013990 | 0.061463 | 0.027911 | -0.017808 | 0.025623 | 21.715 | No |
| rs62313361 | 4 | 73650740 | T/C | -0.020532 | 0.004326 | 0.022096 | 0.008796 | 0.011808 | 0.008145 | 0.008491 | 0.014058 | -0.017586 | 0.028585 | -0.001334 | 0.026440 | 22.526 | No |
| rs9492195 | 6 | 129337036 | G/A | -0.016874 | 0.003515 | 0.021435 | 0.007109 | 0.011442 | 0.006620 | -0.017989 | 0.011387 | 0.004893 | 0.022998 | 0.020433 | 0.021418 | 23.045 | No |
| rs117393687 | 11 | 114581118 | G/A | -0.054465 | 0.011801 | 0.047591 | 0.023312 | 0.059974 | 0.021189 | -0.053226 | 0.038094 | -0.016833 | 0.074588 | 0.127074 | 0.068386 | 21.301 | No |
| rs872087 | 12 | 63394100 | T/A | -0.018055 | 0.003626 | 0.024798 | 0.007163 | 0.008989 | 0.006519 | -0.000607 | 0.011730 | -0.019909 | 0.023238 | 0.020604 | 0.021133 | 24.794 | No |
| rs71427514 | 13 | 91932947 | G/A | -0.048081 | 0.010091 | 0.040443 | 0.019912 | 0.049607 | 0.018802 | -0.038969 | 0.032547 | 0.092264 | 0.064407 | -0.012076 | 0.060777 | 22.703 | No |
| rs80294091 | 16 | 52456796 | G/C | -0.050219 | 0.010829 | 0.050196 | 0.021760 | 0.040477 | 0.020447 | 0.071313 | 0.035064 | -0.019727 | 0.070141 | -0.129780 | 0.065571 | 21.506 | No |
| rs9912591 | 17 | 13935941 | C/T | -0.019064 | 0.003912 | 0.021962 | 0.007932 | 0.015448 | 0.007275 | 0.002238 | 0.012664 | 0.003455 | 0.025594 | 0.001534 | 0.023429 | 23.748 | No |
| rs4968915 | 17 | 66660349 | A/G | 0.016861 | 0.003656 | -0.020723 | 0.007411 | -0.013633 | 0.006761 | 0.010988 | 0.011856 | -0.039066 | 0.024090 | 0.013242 | 0.021975 | 21.269 | No |
| rs77785229 | 18 | 44010734 | T/G | -0.050548 | 0.010396 | 0.084925 | 0.021511 | 0.020669 | 0.020400 | 0.007755 | 0.033694 | 0.021190 | 0.070462 | -0.038987 | 0.066043 | 23.642 | No |
| rs4801181 | 19 | 57193607 | G/C | 0.023202 | 0.004855 | -0.031991 | 0.009937 | -0.012474 | 0.009152 | 0.003692 | 0.015696 | 0.023906 | 0.032005 | -0.032315 | 0.029402 | 22.839 | No |

**Table S521:** Migraine → Diastolic blood pressure (12 SNPs, 0 at the stricter selection threshold)

| | | | | Exposure | | | | | | Outcome | | | | | | | |
|---|---|---|---|---|---|---|---|---|---|---|---|---|---|---|---|---|---|
| SNP | Chr | Position (bp) | EA/OA | $\hat{\gamma}_o$ | SE | $\hat{\gamma}_f$ | SE | $\hat{\gamma}_m$ | SE | $\hat{\beta}_o$ | SE | $\hat{\beta}_f$ | SE | $\hat{\beta}_m$ | SE | $F$ | Strict |
| rs17445317 | 2 | 32985309 | A/G | -0.064754 | 0.013747 | 0.081157 | 0.026258 | 0.054033 | 0.024507 | -0.000035 | 0.042877 | 0.063201 | 0.082298 | -0.050802 | 0.077311 | 22.188 | No |
| rs13098440 | 3 | 170539535 | T/G | -0.020117 | 0.004317 | 0.019367 | 0.008645 | 0.017114 | 0.007931 | 0.015767 | 0.013450 | -0.036678 | 0.027228 | 0.011730 | 0.025014 | 21.715 | No |
| rs62313361 | 4 | 73650740 | T/C | -0.020532 | 0.004326 | 0.022096 | 0.008796 | 0.011808 | 0.008145 | 0.005019 | 0.013540 | -0.006847 | 0.027845 | -0.012393 | 0.025825 | 22.526 | No |
| rs9492195 | 6 | 129337036 | G/A | -0.016874 | 0.003515 | 0.021435 | 0.007109 | 0.011442 | 0.006620 | -0.010498 | 0.010987 | 0.005505 | 0.022399 | 0.005948 | 0.020914 | 23.045 | No |
| rs117393687 | 11 | 114581118 | G/A | -0.054465 | 0.011801 | 0.047591 | 0.023312 | 0.059974 | 0.021189 | 0.042018 | 0.036756 | -0.053395 | 0.073307 | -0.029980 | 0.067016 | 21.301 | No |
| rs872087 | 12 | 63394100 | T/A | -0.018055 | 0.003626 | 0.024798 | 0.007163 | 0.008989 | 0.006519 | 0.003665 | 0.011246 | -0.011840 | 0.022583 | 0.004459 | 0.020596 | 24.794 | No |
| rs71427514 | 13 | 91932947 | G/A | -0.048081 | 0.010091 | 0.040443 | 0.019912 | 0.049607 | 0.018802 | -0.012648 | 0.031430 | 0.036629 | 0.062655 | -0.014484 | 0.059370 | 22.703 | No |
| rs80294091 | 16 | 52456796 | G/C | -0.050219 | 0.010829 | 0.050196 | 0.021760 | 0.040477 | 0.020447 | 0.001577 | 0.033930 | 0.040776 | 0.068710 | -0.034202 | 0.064294 | 21.506 | No |
| rs9912591 | 17 | 13935941 | C/T | -0.019064 | 0.003912 | 0.021962 | 0.007932 | 0.015448 | 0.007275 | 0.005626 | 0.012160 | 0.014181 | 0.024971 | -0.020901 | 0.022919 | 23.748 | No |
| rs4968915 | 17 | 66660349 | A/G | 0.016861 | 0.003656 | -0.020723 | 0.007411 | -0.013633 | 0.006761 | -0.005276 | 0.011379 | 0.006850 | 0.023418 | 0.000065 | 0.021396 | 21.269 | No |
| rs77785229 | 18 | 44010734 | T/G | -0.050548 | 0.010396 | 0.084925 | 0.021511 | 0.020669 | 0.020400 | -0.018777 | 0.032429 | 0.037136 | 0.068099 | 0.011753 | 0.064579 | 23.642 | No |
| rs4801181 | 19 | 57193607 | G/C | 0.023202 | 0.004855 | -0.031991 | 0.009937 | -0.012474 | 0.009152 | -0.005938 | 0.015122 | -0.034793 | 0.031311 | 0.055455 | 0.028871 | 22.839 | No |

**Table S522:** Migraine → Drinks per week (12 SNPs, 0 at the stricter selection threshold)

| | | | | Exposure | | | | | | Outcome | | | | | | | |
|---|---|---|---|---|---|---|---|---|---|---|---|---|---|---|---|---|---|
| SNP | Chr | Position (bp) | EA/OA | $\hat{\gamma}_o$ | SE | $\hat{\gamma}_f$ | SE | $\hat{\gamma}_m$ | SE | $\hat{\beta}_o$ | SE | $\hat{\beta}_f$ | SE | $\hat{\beta}_m$ | SE | $F$ | Strict |
| rs17445317 | 2 | 32985309 | A/G | -0.064754 | 0.013747 | 0.081157 | 0.026258 | 0.054033 | 0.024507 | -0.008594 | 0.071688 | 0.092258 | 0.136789 | -0.111701 | 0.125960 | 22.188 | No |
| rs13098440 | 3 | 170539535 | T/G | -0.020117 | 0.004317 | 0.019367 | 0.008645 | 0.017114 | 0.007931 | 0.075763 | 0.023998 | -0.076742 | 0.049198 | -0.065140 | 0.044835 | 21.715 | No |
| rs62313361 | 4 | 73650740 | T/C | -0.020532 | 0.004326 | 0.022096 | 0.008796 | 0.011808 | 0.008145 | -0.005950 | 0.023741 | -0.016733 | 0.048996 | 0.024366 | 0.046100 | 22.526 | No |
| rs9492195 | 6 | 129337036 | G/A | -0.016874 | 0.003515 | 0.021435 | 0.007109 | 0.011442 | 0.006620 | -0.016345 | 0.019307 | 0.042010 | 0.039222 | -0.009080 | 0.036201 | 23.045 | No |
| rs117393687 | 11 | 114581118 | G/A | -0.054465 | 0.011801 | 0.047591 | 0.023312 | 0.059974 | 0.021189 | 0.022953 | 0.065207 | -0.106648 | 0.121283 | 0.067264 | 0.112907 | 21.301 | No |
| rs872087 | 12 | 63394100 | T/A | -0.018055 | 0.003626 | 0.024798 | 0.007163 | 0.008989 | 0.006519 | -0.022025 | 0.019819 | -0.040243 | 0.039361 | 0.080617 | 0.036173 | 24.794 | No |
| rs71427514 | 13 | 91932947 | G/A | -0.048081 | 0.010091 | 0.040443 | 0.019912 | 0.049607 | 0.018802 | 0.045139 | 0.054722 | 0.096621 | 0.112657 | -0.143413 | 0.110329 | 22.703 | No |
| rs80294091 | 16 | 52456796 | G/C | -0.050219 | 0.010829 | 0.050196 | 0.021760 | 0.040477 | 0.020447 | -0.026107 | 0.058119 | -0.070465 | 0.113213 | 0.126409 | 0.110446 | 21.506 | No |
| rs9912591 | 17 | 13935941 | C/T | -0.019064 | 0.003912 | 0.021962 | 0.007932 | 0.015448 | 0.007275 | -0.001401 | 0.021451 | 0.005360 | 0.043754 | 0.002978 | 0.040384 | 23.748 | No |
| rs4968915 | 17 | 66660349 | A/G | 0.016861 | 0.003656 | -0.020723 | 0.007411 | -0.013633 | 0.006761 | 0.021240 | 0.020300 | -0.063628 | 0.041015 | 0.034649 | 0.037654 | 21.269 | No |
| rs77785229 | 18 | 44010734 | T/G | -0.050548 | 0.010396 | 0.084925 | 0.021511 | 0.020669 | 0.020400 | 0.080913 | 0.054949 | -0.076436 | 0.120829 | -0.060308 | 0.116408 | 23.642 | No |
| rs4801181 | 19 | 57193607 | G/C | 0.023202 | 0.004855 | -0.031991 | 0.009937 | -0.012474 | 0.009152 | -0.052118 | 0.027070 | 0.094408 | 0.054519 | -0.006763 | 0.050354 | 22.839 | No |

**Table S523:** Migraine → Eczema (12 SNPs, 0 at the stricter selection threshold)

| | | | | Exposure | | | | | | Outcome | | | | | | | |
|---|---|---|---|---|---|---|---|---|---|---|---|---|---|---|---|---|---|
| SNP | Chr | Position (bp) | EA/OA | $\hat{\gamma}_o$ | SE | $\hat{\gamma}_f$ | SE | $\hat{\gamma}_m$ | SE | $\hat{\beta}_o$ | SE | $\hat{\beta}_f$ | SE | $\hat{\beta}_m$ | SE | $F$ | Strict |
| rs17445317 | 2 | 32985309 | A/G | -0.064754 | 0.013747 | 0.081157 | 0.026258 | 0.054033 | 0.024507 | -0.013313 | 0.007877 | 0.019630 | 0.015139 | -0.000527 | 0.014417 | 22.188 | No |
| rs13098440 | 3 | 170539535 | T/G | -0.020117 | 0.004317 | 0.019367 | 0.008645 | 0.017114 | 0.007931 | -0.003124 | 0.002499 | -0.001251 | 0.004970 | 0.006306 | 0.004557 | 21.715 | No |
| rs62313361 | 4 | 73650740 | T/C | -0.020532 | 0.004326 | 0.022096 | 0.008796 | 0.011808 | 0.008145 | 0.002756 | 0.002504 | -0.012464 | 0.005117 | 0.006086 | 0.004712 | 22.526 | No |
| rs9492195 | 6 | 129337036 | G/A | -0.016874 | 0.003515 | 0.021435 | 0.007109 | 0.011442 | 0.006620 | -0.000201 | 0.002032 | -0.000464 | 0.004103 | 0.001281 | 0.003828 | 23.045 | No |
| rs117393687 | 11 | 114581118 | G/A | -0.054465 | 0.011801 | 0.047591 | 0.023312 | 0.059974 | 0.021189 | 0.009557 | 0.006778 | -0.016103 | 0.013496 | -0.001721 | 0.012463 | 21.301 | No |
| rs872087 | 12 | 63394100 | T/A | -0.018055 | 0.003626 | 0.024798 | 0.007163 | 0.008989 | 0.006519 | 0.001757 | 0.002098 | -0.000283 | 0.004157 | -0.002413 | 0.003762 | 24.794 | No |
| rs71427514 | 13 | 91932947 | G/A | -0.048081 | 0.010091 | 0.040443 | 0.019912 | 0.049607 | 0.018802 | 0.009659 | 0.005842 | 0.005106 | 0.011461 | -0.020144 | 0.010699 | 22.703 | No |
| rs80294091 | 16 | 52456796 | G/C | -0.050219 | 0.010829 | 0.050196 | 0.021760 | 0.040477 | 0.020447 | -0.011937 | 0.006303 | -0.004726 | 0.012538 | 0.026161 | 0.011803 | 21.506 | No |
| rs9912591 | 17 | 13935941 | C/T | -0.019064 | 0.003912 | 0.021962 | 0.007932 | 0.015448 | 0.007275 | 0.001866 | 0.002265 | -0.001053 | 0.004579 | -0.003326 | 0.004192 | 23.748 | No |
| rs4968915 | 17 | 66660349 | A/G | 0.016861 | 0.003656 | -0.020723 | 0.007411 | -0.013633 | 0.006761 | 0.003014 | 0.002120 | -0.006077 | 0.004294 | -0.000120 | 0.003901 | 21.269 | No |
| rs77785229 | 18 | 44010734 | T/G | -0.050548 | 0.010396 | 0.084925 | 0.021511 | 0.020669 | 0.020400 | -0.001793 | 0.006020 | 0.005646 | 0.012415 | 0.000628 | 0.011704 | 23.642 | No |
| rs4801181 | 19 | 57193607 | G/C | 0.023202 | 0.004855 | -0.031991 | 0.009937 | -0.012474 | 0.009152 | 0.002054 | 0.002807 | 0.001707 | 0.005726 | -0.008612 | 0.005272 | 22.839 | No |

**Table S524:** Migraine → Educational attainment (12 SNPs, 0 at the stricter selection threshold)

| | | | | Exposure | | | | | | Outcome | | | | | | | |
|---|---|---|---|---|---|---|---|---|---|---|---|---|---|---|---|---|---|
| SNP | Chr | Position (bp) | EA/OA | $\hat{\gamma}_o$ | SE | $\hat{\gamma}_f$ | SE | $\hat{\gamma}_m$ | SE | $\hat{\beta}_o$ | SE | $\hat{\beta}_f$ | SE | $\hat{\beta}_m$ | SE | $F$ | Strict |
| rs17445317 | 2 | 32985309 | A/G | -0.064754 | 0.013747 | 0.081157 | 0.026258 | 0.054033 | 0.024507 | 0.041196 | 0.039311 | -0.117975 | 0.074162 | 0.050163 | 0.069847 | 22.188 | No |
| rs13098440 | 3 | 170539535 | T/G | -0.020117 | 0.004317 | 0.019367 | 0.008645 | 0.017114 | 0.007931 | -0.007706 | 0.012289 | -0.040241 | 0.024596 | 0.043617 | 0.022651 | 21.715 | No |
| rs62313361 | 4 | 73650740 | T/C | -0.020532 | 0.004326 | 0.022096 | 0.008796 | 0.011808 | 0.008145 | -0.012690 | 0.012448 | 0.028561 | 0.025215 | -0.004858 | 0.023421 | 22.526 | No |
| rs9492195 | 6 | 129337036 | G/A | -0.016874 | 0.003515 | 0.021435 | 0.007109 | 0.011442 | 0.006620 | -0.014683 | 0.010085 | -0.007620 | 0.020283 | 0.041274 | 0.018986 | 23.045 | No |
| rs117393687 | 11 | 114581118 | G/A | -0.054465 | 0.011801 | 0.047591 | 0.023312 | 0.059974 | 0.021189 | -0.025329 | 0.033827 | 0.002872 | 0.066601 | 0.055836 | 0.061107 | 21.301 | No |
| rs872087 | 12 | 63394100 | T/A | -0.018055 | 0.003626 | 0.024798 | 0.007163 | 0.008989 | 0.006519 | 0.011469 | 0.010254 | -0.028556 | 0.020325 | 0.000447 | 0.018601 | 24.794 | No |
| rs71427514 | 13 | 91932947 | G/A | -0.048081 | 0.010091 | 0.040443 | 0.019912 | 0.049607 | 0.018802 | -0.031543 | 0.028875 | 0.029466 | 0.056338 | 0.011599 | 0.053537 | 22.703 | No |
| rs80294091 | 16 | 52456796 | G/C | -0.050219 | 0.010829 | 0.050196 | 0.021760 | 0.040477 | 0.020447 | -0.020688 | 0.031202 | -0.046720 | 0.062112 | 0.094610 | 0.058027 | 21.506 | No |
| rs9912591 | 17 | 13935941 | C/T | -0.019064 | 0.003912 | 0.021962 | 0.007932 | 0.015448 | 0.007275 | 0.008852 | 0.011096 | -0.017290 | 0.022569 | 0.003043 | 0.020743 | 23.748 | No |
| rs4968915 | 17 | 66660349 | A/G | 0.016861 | 0.003656 | -0.020723 | 0.007411 | -0.013633 | 0.006761 | -0.001471 | 0.010373 | 0.001332 | 0.021086 | 0.006916 | 0.019340 | 21.269 | No |
| rs77785229 | 18 | 44010734 | T/G | -0.050548 | 0.010396 | 0.084925 | 0.021511 | 0.020669 | 0.020400 | -0.020786 | 0.029987 | 0.080744 | 0.061968 | -0.053660 | 0.058953 | 23.642 | No |
| rs4801181 | 19 | 57193607 | G/C | 0.023202 | 0.004855 | -0.031991 | 0.009937 | -0.012474 | 0.009152 | -0.000924 | 0.013845 | 0.007661 | 0.028274 | 0.001319 | 0.026088 | 22.839 | No |

**Table S525:** Migraine → Ever smoked (12 SNPs, 0 at the stricter selection threshold)

| | | | | Exposure | | | | | | Outcome | | | | | | | |
|---|---|---|---|---|---|---|---|---|---|---|---|---|---|---|---|---|---|
| SNP | Chr | Position (bp) | EA/OA | $\hat{\gamma}_o$ | SE | $\hat{\gamma}_f$ | SE | $\hat{\gamma}_m$ | SE | $\hat{\beta}_o$ | SE | $\hat{\beta}_f$ | SE | $\hat{\beta}_m$ | SE | $F$ | Strict |
| rs17445317 | 2 | 32985309 | A/G | -0.064754 | 0.013747 | 0.081157 | 0.026258 | 0.054033 | 0.024507 | 0.025512 | 0.020984 | 0.029903 | 0.040387 | -0.090695 | 0.037897 | 22.188 | No |
| rs13098440 | 3 | 170539535 | T/G | -0.020117 | 0.004317 | 0.019367 | 0.008645 | 0.017114 | 0.007931 | 0.009426 | 0.006621 | -0.016944 | 0.013397 | 0.002078 | 0.012303 | 21.715 | No |
| rs62313361 | 4 | 73650740 | T/C | -0.020532 | 0.004326 | 0.022096 | 0.008796 | 0.011808 | 0.008145 | -0.004236 | 0.006652 | 0.016051 | 0.013667 | -0.005298 | 0.012663 | 22.526 | No |
| rs9492195 | 6 | 129337036 | G/A | -0.016874 | 0.003515 | 0.021435 | 0.007109 | 0.011442 | 0.006620 | -0.008060 | 0.005401 | -0.003040 | 0.011010 | 0.007925 | 0.010276 | 23.045 | No |
| rs117393687 | 11 | 114581118 | G/A | -0.054465 | 0.011801 | 0.047591 | 0.023312 | 0.059974 | 0.021189 | -0.036630 | 0.018107 | 0.016718 | 0.036232 | 0.049782 | 0.033069 | 21.301 | No |
| rs872087 | 12 | 63394100 | T/A | -0.018055 | 0.003626 | 0.024798 | 0.007163 | 0.008989 | 0.006519 | -0.003628 | 0.005538 | -0.008283 | 0.011129 | 0.015501 | 0.010135 | 24.794 | No |
| rs71427514 | 13 | 91932947 | G/A | -0.048081 | 0.010091 | 0.040443 | 0.019912 | 0.049607 | 0.018802 | 0.005695 | 0.015469 | -0.018280 | 0.030724 | 0.017670 | 0.029175 | 22.703 | No |
| rs80294091 | 16 | 52456796 | G/C | -0.050219 | 0.010829 | 0.050196 | 0.021760 | 0.040477 | 0.020447 | 0.013407 | 0.016644 | -0.038003 | 0.033742 | 0.011618 | 0.031664 | 21.506 | No |
| rs9912591 | 17 | 13935941 | C/T | -0.019064 | 0.003912 | 0.021962 | 0.007932 | 0.015448 | 0.007275 | 0.010776 | 0.005992 | -0.012032 | 0.012312 | -0.005522 | 0.011289 | 23.748 | No |
| rs4968915 | 17 | 66660349 | A/G | 0.016861 | 0.003656 | -0.020723 | 0.007411 | -0.013633 | 0.006761 | -0.000395 | 0.005599 | -0.002450 | 0.011516 | 0.004121 | 0.010522 | 21.269 | No |
| rs77785229 | 18 | 44010734 | T/G | -0.050548 | 0.010396 | 0.084925 | 0.021511 | 0.020669 | 0.020400 | -0.031476 | 0.015951 | -0.004687 | 0.033538 | 0.066115 | 0.031720 | 23.642 | No |
| rs4801181 | 19 | 57193607 | G/C | 0.023202 | 0.004855 | -0.031991 | 0.009937 | -0.012474 | 0.009152 | 0.002558 | 0.007445 | 0.020895 | 0.015374 | -0.025803 | 0.014178 | 22.839 | No |

**Table S526:** Migraine $\rightarrow$ Ever used cannabis (12 SNPs, 0 at the stricter selection threshold)

| | | | | Exposure | | | | | | Outcome | | | | | | | |
|---|---|---|---|---|---|---|---|---|---|---|---|---|---|---|---|---|---|
| SNP | Chr | Position (bp) | EA/OA | $\hat{\gamma}_o$ | SE | $\hat{\gamma}_f$ | SE | $\hat{\gamma}_m$ | SE | $\hat{\beta}_o$ | SE | $\hat{\beta}_f$ | SE | $\hat{\beta}_m$ | SE | $F$ | Strict |
| rs17445317 | 2 | 32985309 | A/G | -0.064754 | 0.013747 | 0.081157 | 0.026258 | 0.054033 | 0.024507 | 0.022581 | 0.027908 | -0.018364 | 0.053459 | -0.025876 | 0.049260 | 22.188 | No |
| rs13098440 | 3 | 170539535 | T/G | -0.020117 | 0.004317 | 0.019367 | 0.008645 | 0.017114 | 0.007931 | 0.004959 | 0.009358 | 0.007706 | 0.019252 | -0.024891 | 0.017551 | 21.715 | No |
| rs62313361 | 4 | 73650740 | T/C | -0.020532 | 0.004326 | 0.022096 | 0.008796 | 0.011808 | 0.008145 | -0.003051 | 0.009269 | 0.043076 | 0.019196 | -0.046136 | 0.018050 | 22.526 | No |
| rs9492195 | 6 | 129337036 | G/A | -0.016874 | 0.003515 | 0.021435 | 0.007109 | 0.011442 | 0.006620 | 0.003890 | 0.007533 | -0.015869 | 0.015352 | 0.001054 | 0.014174 | 23.045 | No |
| rs117393687 | 11 | 114581118 | G/A | -0.054465 | 0.011801 | 0.047591 | 0.023312 | 0.059974 | 0.021189 | -0.036065 | 0.025428 | 0.047786 | 0.047428 | 0.010829 | 0.044173 | 21.301 | No |
| rs872087 | 12 | 63394100 | T/A | -0.018055 | 0.003626 | 0.024798 | 0.007163 | 0.008989 | 0.006519 | -0.004773 | 0.007726 | 0.020960 | 0.015395 | -0.010743 | 0.014154 | 24.794 | No |
| rs71427514 | 13 | 91932947 | G/A | -0.048081 | 0.010091 | 0.040443 | 0.019912 | 0.049607 | 0.018802 | -0.019893 | 0.021362 | 0.047059 | 0.044099 | -0.004116 | 0.043186 | 22.703 | No |
| rs80294091 | 16 | 52456796 | G/C | -0.050219 | 0.010829 | 0.050196 | 0.021760 | 0.040477 | 0.020447 | 0.021341 | 0.022744 | -0.073141 | 0.044562 | 0.041050 | 0.043653 | 21.506 | No |
| rs9912591 | 17 | 13935941 | C/T | -0.019064 | 0.003912 | 0.021962 | 0.007932 | 0.015448 | 0.007275 | 0.005433 | 0.008364 | -0.012115 | 0.017162 | 0.000271 | 0.015859 | 23.748 | No |
| rs4968915 | 17 | 66660349 | A/G | 0.016861 | 0.003656 | -0.020723 | 0.007411 | -0.013633 | 0.006761 | -0.011403 | 0.007917 | -0.014966 | 0.016085 | 0.036152 | 0.014778 | 21.269 | No |
| rs77785229 | 18 | 44010734 | T/G | -0.050548 | 0.010396 | 0.084925 | 0.021511 | 0.020669 | 0.020400 | -0.038882 | 0.021443 | 0.093338 | 0.047277 | -0.019337 | 0.045549 | 23.642 | No |
| rs4801181 | 19 | 57193607 | G/C | 0.023202 | 0.004855 | -0.031991 | 0.009937 | -0.012474 | 0.009152 | -0.016746 | 0.010555 | 0.024655 | 0.021352 | 0.013632 | 0.019725 | 22.839 | No |

**Table S527:** Migraine $\rightarrow$ $FEV_1$ (12 SNPs, 0 at the stricter selection threshold)

| | | | | Exposure | | | | | | Outcome | | | | | | | |
|---|---|---|---|---|---|---|---|---|---|---|---|---|---|---|---|---|---|
| SNP | Chr | Position (bp) | EA/OA | $\hat{\gamma}_o$ | SE | $\hat{\gamma}_f$ | SE | $\hat{\gamma}_m$ | SE | $\hat{\beta}_o$ | SE | $\hat{\beta}_f$ | SE | $\hat{\beta}_m$ | SE | $F$ | Strict |
| rs17445317 | 2 | 32985309 | A/G | -0.064754 | 0.013747 | 0.081157 | 0.026258 | 0.054033 | 0.024507 | -0.005945 | 0.039780 | 0.015273 | 0.075532 | -0.012883 | 0.070473 | 22.188 | No |
| rs13098440 | 3 | 170539535 | T/G | -0.020117 | 0.004317 | 0.019367 | 0.008645 | 0.017114 | 0.007931 | -0.011545 | 0.012496 | 0.039609 | 0.025128 | -0.025353 | 0.023088 | 21.715 | No |
| rs62313361 | 4 | 73650740 | T/C | -0.020532 | 0.004326 | 0.022096 | 0.008796 | 0.011808 | 0.008145 | 0.022633 | 0.012566 | -0.070870 | 0.025603 | 0.038317 | 0.023668 | 22.526 | No |
| rs9492195 | 6 | 129337036 | G/A | -0.016874 | 0.003515 | 0.021435 | 0.007109 | 0.011442 | 0.006620 | -0.012788 | 0.010228 | 0.023470 | 0.020592 | 0.008873 | 0.019177 | 23.045 | No |
| rs117393687 | 11 | 114581118 | G/A | -0.054465 | 0.011801 | 0.047591 | 0.023312 | 0.059974 | 0.021189 | -0.019654 | 0.034251 | -0.005944 | 0.067492 | 0.040721 | 0.061813 | 21.301 | No |
| rs872087 | 12 | 63394100 | T/A | -0.018055 | 0.003626 | 0.024798 | 0.007163 | 0.008989 | 0.006519 | -0.014629 | 0.010474 | 0.003992 | 0.020765 | 0.024970 | 0.018877 | 24.794 | No |
| rs71427514 | 13 | 91932947 | G/A | -0.048081 | 0.010091 | 0.040443 | 0.019912 | 0.049607 | 0.018802 | 0.012588 | 0.029250 | -0.089377 | 0.057339 | 0.065524 | 0.054250 | 22.703 | No |
| rs80294091 | 16 | 52456796 | G/C | -0.050219 | 0.010829 | 0.050196 | 0.021760 | 0.040477 | 0.020447 | -0.081904 | 0.031428 | 0.157248 | 0.063298 | 0.006886 | 0.059233 | 21.506 | No |
| rs9912591 | 17 | 13935941 | C/T | -0.019064 | 0.003912 | 0.021962 | 0.007932 | 0.015448 | 0.007275 | -0.005217 | 0.011339 | 0.014962 | 0.023069 | 0.002470 | 0.021145 | 23.748 | No |
| rs4968915 | 17 | 66660349 | A/G | 0.016861 | 0.003656 | -0.020723 | 0.007411 | -0.013633 | 0.006761 | 0.002786 | 0.010583 | 0.031055 | 0.021502 | -0.040101 | 0.019648 | 21.269 | No |
| rs77785229 | 18 | 44010734 | T/G | -0.050548 | 0.010396 | 0.084925 | 0.021511 | 0.020669 | 0.020400 | 0.010470 | 0.030118 | 0.080931 | 0.062667 | -0.078344 | 0.059315 | 23.642 | No |
| rs4801181 | 19 | 57193607 | G/C | 0.023202 | 0.004855 | -0.031991 | 0.009937 | -0.012474 | 0.009152 | -0.002221 | 0.014032 | 0.011157 | 0.028765 | -0.005847 | 0.026634 | 22.839 | No |

**Table S528:** Migraine → Hay fever (12 SNPs, 0 at the stricter selection threshold)

| | | | | Exposure | | | | | | Outcome | | | | | | | |
|---|---|---|---|---|---|---|---|---|---|---|---|---|---|---|---|---|---|
| SNP | Chr | Position (bp) | EA/OA | $\hat{\gamma}_o$ | SE | $\hat{\gamma}_f$ | SE | $\hat{\gamma}_m$ | SE | $\hat{\beta}_o$ | SE | $\hat{\beta}_f$ | SE | $\hat{\beta}_m$ | SE | $F$ | Strict |
| rs17445317 | 2 | 32985309 | A/G | -0.064754 | 0.013747 | 0.081157 | 0.026258 | 0.054033 | 0.024507 | -0.004318 | 0.017174 | -0.024141 | 0.033463 | 0.039541 | 0.031792 | 22.188 | No |
| rs13098440 | 3 | 170539535 | T/G | -0.020117 | 0.004317 | 0.019367 | 0.008645 | 0.017114 | 0.007931 | 0.002516 | 0.005445 | -0.015541 | 0.011111 | 0.011986 | 0.010193 | 21.715 | No |
| rs62313361 | 4 | 73650740 | T/C | -0.020532 | 0.004326 | 0.022096 | 0.008796 | 0.011808 | 0.008145 | -0.001316 | 0.005454 | 0.009319 | 0.011412 | -0.007908 | 0.010645 | 22.526 | No |
| rs9492195 | 6 | 129337036 | G/A | -0.016874 | 0.003515 | 0.021435 | 0.007109 | 0.011442 | 0.006620 | -0.007872 | 0.004416 | 0.008087 | 0.009168 | 0.006483 | 0.008577 | 23.045 | No |
| rs117393687 | 11 | 114581118 | G/A | -0.054465 | 0.011801 | 0.047591 | 0.023312 | 0.059974 | 0.021189 | 0.023874 | 0.014854 | -0.040615 | 0.030126 | -0.004055 | 0.027524 | 21.301 | No |
| rs872087 | 12 | 63394100 | T/A | -0.018055 | 0.003626 | 0.024798 | 0.007163 | 0.008989 | 0.006519 | -0.001249 | 0.004562 | 0.001349 | 0.009280 | 0.004656 | 0.008478 | 24.794 | No |
| rs71427514 | 13 | 91932947 | G/A | -0.048081 | 0.010091 | 0.040443 | 0.019912 | 0.049607 | 0.018802 | -0.004540 | 0.012699 | 0.019616 | 0.025659 | -0.016782 | 0.024381 | 22.703 | No |
| rs80294091 | 16 | 52456796 | G/C | -0.050219 | 0.010829 | 0.050196 | 0.021760 | 0.040477 | 0.020447 | -0.001734 | 0.013731 | -0.014894 | 0.028436 | 0.026571 | 0.026831 | 21.506 | No |
| rs9912591 | 17 | 13935941 | C/T | -0.019064 | 0.003912 | 0.021962 | 0.007932 | 0.015448 | 0.007275 | 0.006724 | 0.004941 | -0.016331 | 0.010210 | 0.002144 | 0.009404 | 23.748 | No |
| rs4968915 | 17 | 66660349 | A/G | 0.016861 | 0.003656 | -0.020723 | 0.007411 | -0.013633 | 0.006761 | 0.010004 | 0.004610 | -0.002718 | 0.009517 | -0.014366 | 0.008705 | 21.269 | No |
| rs77785229 | 18 | 44010734 | T/G | -0.050548 | 0.010396 | 0.084925 | 0.021511 | 0.020669 | 0.020400 | -0.011024 | 0.013140 | -0.025988 | 0.027673 | 0.044255 | 0.026393 | 23.642 | No |
| rs4801181 | 19 | 57193607 | G/C | 0.023202 | 0.004855 | -0.031991 | 0.009937 | -0.012474 | 0.009152 | 0.014317 | 0.006117 | -0.011809 | 0.012780 | -0.013240 | 0.011802 | 22.839 | No |

**Table S529:** Migraine → HDL cholesterol (12 SNPs, 0 at the stricter selection threshold)

| | | | | Exposure | | | | | | Outcome | | | | | | | |
|---|---|---|---|---|---|---|---|---|---|---|---|---|---|---|---|---|---|
| SNP | Chr | Position (bp) | EA/OA | $\hat{\gamma}_o$ | SE | $\hat{\gamma}_f$ | SE | $\hat{\gamma}_m$ | SE | $\hat{\beta}_o$ | SE | $\hat{\beta}_f$ | SE | $\hat{\beta}_m$ | SE | $F$ | Strict |
| rs17445317 | 2 | 32985309 | A/G | -0.064754 | 0.013747 | 0.081157 | 0.026258 | 0.054033 | 0.024507 | 0.031604 | 0.045163 | -0.020217 | 0.085205 | -0.028399 | 0.081393 | 22.188 | No |
| rs13098440 | 3 | 170539535 | T/G | -0.020117 | 0.004317 | 0.019367 | 0.008645 | 0.017114 | 0.007931 | 0.017894 | 0.014116 | -0.044866 | 0.028553 | 0.004831 | 0.026299 | 21.715 | No |
| rs62313361 | 4 | 73650740 | T/C | -0.020532 | 0.004326 | 0.022096 | 0.008796 | 0.011808 | 0.008145 | -0.002890 | 0.014248 | -0.011055 | 0.029253 | 0.018679 | 0.027150 | 22.526 | No |
| rs9492195 | 6 | 129337036 | G/A | -0.016874 | 0.003515 | 0.021435 | 0.007109 | 0.011442 | 0.006620 | 0.011232 | 0.011513 | -0.018841 | 0.023379 | -0.008847 | 0.021925 | 23.045 | No |
| rs117393687 | 11 | 114581118 | G/A | -0.054465 | 0.011801 | 0.047591 | 0.023312 | 0.059974 | 0.021189 | 0.026905 | 0.038890 | 0.034148 | 0.078086 | -0.049164 | 0.071148 | 21.301 | No |
| rs872087 | 12 | 63394100 | T/A | -0.018055 | 0.003626 | 0.024798 | 0.007163 | 0.008989 | 0.006519 | 0.014013 | 0.011787 | -0.019035 | 0.023665 | -0.012637 | 0.021690 | 24.794 | No |
| rs71427514 | 13 | 91932947 | G/A | -0.048081 | 0.010091 | 0.040443 | 0.019912 | 0.049607 | 0.018802 | 0.003090 | 0.033079 | -0.014712 | 0.065974 | 0.018361 | 0.062212 | 22.703 | No |
| rs80294091 | 16 | 52456796 | G/C | -0.050219 | 0.010829 | 0.050196 | 0.021760 | 0.040477 | 0.020447 | -0.013614 | 0.035557 | 0.019155 | 0.071724 | 0.041704 | 0.066773 | 21.506 | No |
| rs9912591 | 17 | 13935941 | C/T | -0.019064 | 0.003912 | 0.021962 | 0.007932 | 0.015448 | 0.007275 | -0.011306 | 0.012756 | 0.018752 | 0.026159 | -0.005090 | 0.024013 | 23.748 | No |
| rs4968915 | 17 | 66660349 | A/G | 0.016861 | 0.003656 | -0.020723 | 0.007411 | -0.013633 | 0.006761 | 0.012380 | 0.011930 | -0.016168 | 0.024462 | -0.001528 | 0.022437 | 21.269 | No |
| rs77785229 | 18 | 44010734 | T/G | -0.050548 | 0.010396 | 0.084925 | 0.021511 | 0.020669 | 0.020400 | 0.066218 | 0.034420 | -0.084806 | 0.071822 | -0.022310 | 0.068466 | 23.642 | No |
| rs4801181 | 19 | 57193607 | G/C | 0.023202 | 0.004855 | -0.031991 | 0.009937 | -0.012474 | 0.009152 | -0.026480 | 0.015828 | 0.047094 | 0.032827 | 0.002897 | 0.030330 | 22.839 | No |

**Table S530:** Migraine → Height (12 SNPs, 0 at the stricter selection threshold)

| | | | | Exposure | | | | | | Outcome | | | | | | | |
|---|---|---|---|---|---|---|---|---|---|---|---|---|---|---|---|---|---|
| SNP | Chr | Position (bp) | EA/OA | $\hat{\gamma}_o$ | SE | $\hat{\gamma}_f$ | SE | $\hat{\gamma}_m$ | SE | $\hat{\beta}_o$ | SE | $\hat{\beta}_f$ | SE | $\hat{\beta}_m$ | SE | $F$ | Strict |
| rs17445317 | 2 | 32985309 | A/G | -0.064754 | 0.013747 | 0.081157 | 0.026258 | 0.054033 | 0.024507 | 0.066101 | 0.035440 | -0.031428 | 0.066492 | -0.074024 | 0.062466 | 22.188 | No |
| rs13098440 | 3 | 170539535 | T/G | -0.020117 | 0.004317 | 0.019367 | 0.008645 | 0.017114 | 0.007931 | 0.008845 | 0.011070 | -0.043618 | 0.022011 | 0.022949 | 0.020345 | 21.715 | No |
| rs62313361 | 4 | 73650740 | T/C | -0.020532 | 0.004326 | 0.022096 | 0.008796 | 0.011808 | 0.008145 | -0.015597 | 0.011264 | 0.023585 | 0.022526 | -0.015518 | 0.020957 | 22.526 | No |
| rs9492195 | 6 | 129337036 | G/A | -0.016874 | 0.003515 | 0.021435 | 0.007109 | 0.011442 | 0.006620 | -0.013276 | 0.009124 | 0.020456 | 0.018182 | 0.011493 | 0.017070 | 23.045 | No |
| rs117393687 | 11 | 114581118 | G/A | -0.054465 | 0.011801 | 0.047591 | 0.023312 | 0.059974 | 0.021189 | -0.000935 | 0.030603 | 0.144827 | 0.059742 | -0.152827 | 0.054894 | 21.301 | No |
| rs872087 | 12 | 63394100 | T/A | -0.018055 | 0.003626 | 0.024798 | 0.007163 | 0.008989 | 0.006519 | 0.003658 | 0.009229 | -0.001582 | 0.018131 | -0.003060 | 0.016646 | 24.794 | No |
| rs71427514 | 13 | 91932947 | G/A | -0.048081 | 0.010091 | 0.040443 | 0.019912 | 0.049607 | 0.018802 | -0.018384 | 0.026063 | 0.094656 | 0.049883 | -0.042992 | 0.047902 | 22.703 | No |
| rs80294091 | 16 | 52456796 | G/C | -0.050219 | 0.010829 | 0.050196 | 0.021760 | 0.040477 | 0.020447 | 0.004480 | 0.028157 | 0.038959 | 0.055416 | -0.027961 | 0.051814 | 21.506 | No |
| rs9912591 | 17 | 13935941 | C/T | -0.019064 | 0.003912 | 0.021962 | 0.007932 | 0.015448 | 0.007275 | -0.011784 | 0.010014 | 0.000327 | 0.020166 | 0.020794 | 0.018579 | 23.748 | No |
| rs4968915 | 17 | 66660349 | A/G | 0.016861 | 0.003656 | -0.020723 | 0.007411 | -0.013633 | 0.006761 | 0.003621 | 0.009335 | 0.005707 | 0.018802 | -0.015588 | 0.017319 | 21.269 | No |
| rs77785229 | 18 | 44010734 | T/G | -0.050548 | 0.010396 | 0.084925 | 0.021511 | 0.020669 | 0.020400 | -0.067831 | 0.027153 | 0.094919 | 0.055464 | 0.050109 | 0.052722 | 23.642 | No |
| rs4801181 | 19 | 57193607 | G/C | 0.023202 | 0.004855 | -0.031991 | 0.009937 | -0.012474 | 0.009152 | 0.001093 | 0.012498 | -0.011323 | 0.025258 | 0.018563 | 0.023386 | 22.839 | No |

**Table S531:** Migraine → Hourly income (12 SNPs, 0 at the stricter selection threshold)

| | | | | Exposure | | | | | | Outcome | | | | | | | |
|---|---|---|---|---|---|---|---|---|---|---|---|---|---|---|---|---|---|
| SNP | Chr | Position (bp) | EA/OA | $\hat{\gamma}_o$ | SE | $\hat{\gamma}_f$ | SE | $\hat{\gamma}_m$ | SE | $\hat{\beta}_o$ | SE | $\hat{\beta}_f$ | SE | $\hat{\beta}_m$ | SE | $F$ | Strict |
| rs17445317 | 2 | 32985309 | A/G | -0.064754 | 0.013747 | 0.081157 | 0.026258 | 0.054033 | 0.024507 | 0.123502 | 0.050652 | -0.170288 | 0.090482 | -0.072932 | 0.083847 | 22.188 | No |
| rs13098440 | 3 | 170539535 | T/G | -0.020117 | 0.004317 | 0.019367 | 0.008645 | 0.017114 | 0.007931 | 0.033056 | 0.016160 | -0.076763 | 0.029814 | -0.004469 | 0.027014 | 21.715 | No |
| rs62313361 | 4 | 73650740 | T/C | -0.020532 | 0.004326 | 0.022096 | 0.008796 | 0.011808 | 0.008145 | -0.026445 | 0.016403 | 0.016551 | 0.030631 | 0.038857 | 0.028030 | 22.526 | No |
| rs9492195 | 6 | 129337036 | G/A | -0.016874 | 0.003515 | 0.021435 | 0.007109 | 0.011442 | 0.006620 | 0.012852 | 0.013258 | 0.032419 | 0.024521 | -0.045252 | 0.022521 | 23.045 | No |
| rs117393687 | 11 | 114581118 | G/A | -0.054465 | 0.011801 | 0.047591 | 0.023312 | 0.059974 | 0.021189 | -0.031592 | 0.045093 | 0.024932 | 0.081174 | 0.085760 | 0.072558 | 21.301 | No |
| rs872087 | 12 | 63394100 | T/A | -0.018055 | 0.003626 | 0.024798 | 0.007163 | 0.008989 | 0.006519 | 0.008889 | 0.013636 | -0.018844 | 0.024937 | 0.004777 | 0.022325 | 24.794 | No |
| rs71427514 | 13 | 91932947 | G/A | -0.048081 | 0.010091 | 0.040443 | 0.019912 | 0.049607 | 0.018802 | 0.008891 | 0.038049 | -0.020611 | 0.068834 | 0.002380 | 0.063892 | 22.703 | No |
| rs80294091 | 16 | 52456796 | G/C | -0.050219 | 0.010829 | 0.050196 | 0.021760 | 0.040477 | 0.020447 | 0.039631 | 0.041424 | -0.147727 | 0.076390 | 0.070930 | 0.069849 | 21.506 | No |
| rs9912591 | 17 | 13935941 | C/T | -0.019064 | 0.003912 | 0.021962 | 0.007932 | 0.015448 | 0.007275 | -0.006293 | 0.014633 | 0.007216 | 0.027478 | 0.008594 | 0.024858 | 23.748 | No |
| rs4968915 | 17 | 66660349 | A/G | 0.016861 | 0.003656 | -0.020723 | 0.007411 | -0.013633 | 0.006761 | 0.014873 | 0.013669 | -0.007766 | 0.025728 | -0.006083 | 0.023202 | 21.269 | No |
| rs77785229 | 18 | 44010734 | T/G | -0.050548 | 0.010396 | 0.084925 | 0.021511 | 0.020669 | 0.020400 | -0.019064 | 0.039272 | 0.102867 | 0.074318 | -0.052789 | 0.069414 | 23.642 | No |
| rs4801181 | 19 | 57193607 | G/C | 0.023202 | 0.004855 | -0.031991 | 0.009937 | -0.012474 | 0.009152 | -0.005392 | 0.018155 | 0.008028 | 0.034400 | -0.000914 | 0.031301 | 22.839 | No |

**Table S532:** Migraine → Household income (12 SNPs, 0 at the stricter selection threshold)

| | | | | Exposure | | | | | | Outcome | | | | | | | |
|---|---|---|---|---|---|---|---|---|---|---|---|---|---|---|---|---|---|
| SNP | Chr | Position (bp) | EA/OA | $\hat{\gamma}_o$ | SE | $\hat{\gamma}_f$ | SE | $\hat{\gamma}_m$ | SE | $\hat{\beta}_o$ | SE | $\hat{\beta}_f$ | SE | $\hat{\beta}_m$ | SE | $F$ | Strict |
| rs17445317 | 2 | 32985309 | A/G | -0.064754 | 0.013747 | 0.081157 | 0.026258 | 0.054033 | 0.024507 | 0.048307 | 0.041575 | -0.156175 | 0.079092 | 0.040799 | 0.074505 | 22.188 | No |
| rs13098440 | 3 | 170539535 | T/G | -0.020117 | 0.004317 | 0.019367 | 0.008645 | 0.017114 | 0.007931 | -0.000953 | 0.013207 | -0.027505 | 0.026097 | 0.019252 | 0.023820 | 21.715 | No |
| rs62313361 | 4 | 73650740 | T/C | -0.020532 | 0.004326 | 0.022096 | 0.008796 | 0.011808 | 0.008145 | 0.011003 | 0.013251 | 0.023912 | 0.026572 | -0.043883 | 0.024579 | 22.526 | No |
| rs9492195 | 6 | 129337036 | G/A | -0.016874 | 0.003515 | 0.021435 | 0.007109 | 0.011442 | 0.006620 | -0.003120 | 0.010789 | 0.011307 | 0.021504 | 0.010699 | 0.019980 | 23.045 | No |
| rs117393687 | 11 | 114581118 | G/A | -0.054465 | 0.011801 | 0.047591 | 0.023312 | 0.059974 | 0.021189 | -0.065242 | 0.036317 | -0.036957 | 0.070370 | 0.137913 | 0.064057 | 21.301 | No |
| rs872087 | 12 | 63394100 | T/A | -0.018055 | 0.003626 | 0.024798 | 0.007163 | 0.008989 | 0.006519 | 0.003958 | 0.011063 | -0.009212 | 0.021637 | 0.002219 | 0.019665 | 24.794 | No |
| rs71427514 | 13 | 91932947 | G/A | -0.048081 | 0.010091 | 0.040443 | 0.019912 | 0.049607 | 0.018802 | -0.022194 | 0.031172 | -0.003090 | 0.059885 | 0.040210 | 0.056974 | 22.703 | No |
| rs80294091 | 16 | 52456796 | G/C | -0.050219 | 0.010829 | 0.050196 | 0.021760 | 0.040477 | 0.020447 | -0.022354 | 0.032885 | 0.047049 | 0.065679 | 0.009709 | 0.060903 | 21.506 | No |
| rs9912591 | 17 | 13935941 | C/T | -0.019064 | 0.003912 | 0.021962 | 0.007932 | 0.015448 | 0.007275 | 0.003960 | 0.011941 | -0.008789 | 0.023915 | -0.001735 | 0.021847 | 23.748 | No |
| rs4968915 | 17 | 66660349 | A/G | 0.016861 | 0.003656 | -0.020723 | 0.007411 | -0.013633 | 0.006761 | 0.017743 | 0.011175 | 0.012869 | 0.022454 | -0.055858 | 0.020390 | 21.269 | No |
| rs77785229 | 18 | 44010734 | T/G | -0.050548 | 0.010396 | 0.084925 | 0.021511 | 0.020669 | 0.020400 | 0.050731 | 0.031842 | -0.005941 | 0.065242 | -0.067968 | 0.061633 | 23.642 | No |
| rs4801181 | 19 | 57193607 | G/C | 0.023202 | 0.004855 | -0.031991 | 0.009937 | -0.012474 | 0.009152 | -0.006890 | 0.014961 | 0.022748 | 0.029936 | -0.004618 | 0.027460 | 22.839 | No |

**Table S533:** Migraine → Morningness (12 SNPs, 0 at the stricter selection threshold)

| | | | | Exposure | | | | | | Outcome | | | | | | | |
|---|---|---|---|---|---|---|---|---|---|---|---|---|---|---|---|---|---|
| SNP | Chr | Position (bp) | EA/OA | $\hat{\gamma}_o$ | SE | $\hat{\gamma}_f$ | SE | $\hat{\gamma}_m$ | SE | $\hat{\beta}_o$ | SE | $\hat{\beta}_f$ | SE | $\hat{\beta}_m$ | SE | $F$ | Strict |
| rs17445317 | 2 | 32985309 | A/G | -0.064754 | 0.013747 | 0.081157 | 0.026258 | 0.054033 | 0.024507 | -0.084175 | 0.042869 | 0.047129 | 0.081914 | 0.130350 | 0.076856 | 22.188 | No |
| rs13098440 | 3 | 170539535 | T/G | -0.020117 | 0.004317 | 0.019367 | 0.008645 | 0.017114 | 0.007931 | 0.008450 | 0.013573 | -0.003818 | 0.027206 | -0.015036 | 0.024959 | 21.715 | No |
| rs62313361 | 4 | 73650740 | T/C | -0.020532 | 0.004326 | 0.022096 | 0.008796 | 0.011808 | 0.008145 | 0.009366 | 0.013610 | -0.022786 | 0.027713 | 0.013975 | 0.025664 | 22.526 | No |
| rs9492195 | 6 | 129337036 | G/A | -0.016874 | 0.003515 | 0.021435 | 0.007109 | 0.011442 | 0.006620 | 0.002027 | 0.011051 | 0.031457 | 0.022340 | -0.031067 | 0.020832 | 23.045 | No |
| rs117393687 | 11 | 114581118 | G/A | -0.054465 | 0.011801 | 0.047591 | 0.023312 | 0.059974 | 0.021189 | 0.016957 | 0.037062 | 0.106012 | 0.073550 | -0.139787 | 0.067032 | 21.301 | No |
| rs872087 | 12 | 63394100 | T/A | -0.018055 | 0.003626 | 0.024798 | 0.007163 | 0.008989 | 0.006519 | -0.000785 | 0.011369 | -0.015562 | 0.022583 | 0.010462 | 0.020544 | 24.794 | No |
| rs71427514 | 13 | 91932947 | G/A | -0.048081 | 0.010091 | 0.040443 | 0.019912 | 0.049607 | 0.018802 | -0.025773 | 0.031694 | -0.112635 | 0.062357 | 0.146304 | 0.059175 | 22.703 | No |
| rs80294091 | 16 | 52456796 | G/C | -0.050219 | 0.010829 | 0.050196 | 0.021760 | 0.040477 | 0.020447 | -0.022183 | 0.034039 | 0.111626 | 0.068419 | -0.037762 | 0.064087 | 21.506 | No |
| rs9912591 | 17 | 13935941 | C/T | -0.019064 | 0.003912 | 0.021962 | 0.007932 | 0.015448 | 0.007275 | 0.009692 | 0.012291 | -0.000515 | 0.024994 | -0.018774 | 0.022894 | 23.748 | No |
| rs4968915 | 17 | 66660349 | A/G | 0.016861 | 0.003656 | -0.020723 | 0.007411 | -0.013633 | 0.006761 | -0.005812 | 0.011496 | 0.014444 | 0.023378 | -0.000204 | 0.021329 | 21.269 | No |
| rs77785229 | 18 | 44010734 | T/G | -0.050548 | 0.010396 | 0.084925 | 0.021511 | 0.020669 | 0.020400 | 0.008206 | 0.032547 | -0.007545 | 0.067948 | -0.021430 | 0.064137 | 23.642 | No |
| rs4801181 | 19 | 57193607 | G/C | 0.023202 | 0.004855 | -0.031991 | 0.009937 | -0.012474 | 0.009152 | -0.012335 | 0.015265 | 0.033130 | 0.031206 | -0.003018 | 0.028757 | 22.839 | No |

**Table S534:** Migraine → Myopia (12 SNPs, 0 at the stricter selection threshold)

| | | | | Exposure | | | | | | Outcome | | | | | | | |
|---|---|---|---|---|---|---|---|---|---|---|---|---|---|---|---|---|---|
| SNP | Chr | Position (bp) | EA/OA | $\hat{\gamma}_o$ | SE | $\hat{\gamma}_f$ | SE | $\hat{\gamma}_m$ | SE | $\hat{\beta}_o$ | SE | $\hat{\beta}_f$ | SE | $\hat{\beta}_m$ | SE | $F$ | Strict |
| rs17445317 | 2 | 32985309 | A/G | -0.064754 | 0.013747 | 0.081157 | 0.026258 | 0.054033 | 0.024507 | -0.013030 | 0.031357 | -0.030386 | 0.053497 | 0.047338 | 0.048897 | 22.188 | No |
| rs13098440 | 3 | 170539535 | T/G | -0.020117 | 0.004317 | 0.019367 | 0.008645 | 0.017114 | 0.007931 | 0.019722 | 0.010159 | -0.020647 | 0.017839 | -0.021198 | 0.015977 | 21.715 | No |
| rs62313361 | 4 | 73650740 | T/C | -0.020532 | 0.004326 | 0.022096 | 0.008796 | 0.011808 | 0.008145 | -0.009417 | 0.010146 | 0.012707 | 0.018282 | 0.003648 | 0.016627 | 22.526 | No |
| rs9492195 | 6 | 129337036 | G/A | -0.016874 | 0.003515 | 0.021435 | 0.007109 | 0.011442 | 0.006620 | -0.001144 | 0.008159 | 0.011512 | 0.014600 | -0.007720 | 0.013338 | 23.045 | No |
| rs117393687 | 11 | 114581118 | G/A | -0.054465 | 0.011801 | 0.047591 | 0.023312 | 0.059974 | 0.021189 | -0.003232 | 0.027359 | -0.033213 | 0.048774 | 0.036328 | 0.042495 | 21.301 | No |
| rs872087 | 12 | 63394100 | T/A | -0.018055 | 0.003626 | 0.024798 | 0.007163 | 0.008989 | 0.006519 | -0.012154 | 0.008411 | 0.011972 | 0.014733 | 0.009350 | 0.013129 | 24.794 | No |
| rs71427514 | 13 | 91932947 | G/A | -0.048081 | 0.010091 | 0.040443 | 0.019912 | 0.049607 | 0.018802 | -0.027154 | 0.023590 | -0.009588 | 0.040854 | 0.064996 | 0.036936 | 22.703 | No |
| rs80294091 | 16 | 52456796 | G/C | -0.050219 | 0.010829 | 0.050196 | 0.021760 | 0.040477 | 0.020447 | 0.005254 | 0.024598 | 0.040773 | 0.043973 | -0.048742 | 0.041824 | 21.506 | No |
| rs9912591 | 17 | 13935941 | C/T | -0.019064 | 0.003912 | 0.021962 | 0.007932 | 0.015448 | 0.007275 | 0.000052 | 0.009103 | 0.006199 | 0.016147 | -0.013365 | 0.014416 | 23.748 | No |
| rs4968915 | 17 | 66660349 | A/G | 0.016861 | 0.003656 | -0.020723 | 0.007411 | -0.013633 | 0.006761 | 0.004584 | 0.008519 | 0.017143 | 0.015414 | -0.025981 | 0.013749 | 21.269 | No |
| rs77785229 | 18 | 44010734 | T/G | -0.050548 | 0.010396 | 0.084925 | 0.021511 | 0.020669 | 0.020400 | -0.022073 | 0.024208 | 0.048452 | 0.045390 | -0.014167 | 0.042991 | 23.642 | No |
| rs4801181 | 19 | 57193607 | G/C | 0.023202 | 0.004855 | -0.031991 | 0.009937 | -0.012474 | 0.009152 | 0.027886 | 0.011305 | -0.041637 | 0.020304 | -0.005373 | 0.018436 | 22.839 | No |

**Table S535:** Migraine → Neuroticism (12 SNPs, 0 at the stricter selection threshold)

| | | | | Exposure | | | | | | Outcome | | | | | | | |
|---|---|---|---|---|---|---|---|---|---|---|---|---|---|---|---|---|---|
| SNP | Chr | Position (bp) | EA/OA | $\hat{\gamma}_o$ | SE | $\hat{\gamma}_f$ | SE | $\hat{\gamma}_m$ | SE | $\hat{\beta}_o$ | SE | $\hat{\beta}_f$ | SE | $\hat{\beta}_m$ | SE | $F$ | Strict |
| rs17445317 | 2 | 32985309 | A/G | -0.064754 | 0.013747 | 0.081157 | 0.026258 | 0.054033 | 0.024507 | -0.088693 | 0.047701 | 0.004425 | 0.088922 | 0.127773 | 0.084192 | 22.188 | No |
| rs13098440 | 3 | 170539535 | T/G | -0.020117 | 0.004317 | 0.019367 | 0.008645 | 0.017114 | 0.007931 | -0.030199 | 0.014982 | 0.076280 | 0.029571 | -0.028105 | 0.026975 | 21.715 | No |
| rs62313361 | 4 | 73650740 | T/C | -0.020532 | 0.004326 | 0.022096 | 0.008796 | 0.011808 | 0.008145 | 0.001103 | 0.015025 | 0.010695 | 0.030238 | 0.002128 | 0.027877 | 22.526 | No |
| rs9492195 | 6 | 129337036 | G/A | -0.016874 | 0.003515 | 0.021435 | 0.007109 | 0.011442 | 0.006620 | -0.002451 | 0.012180 | 0.007927 | 0.024497 | -0.009948 | 0.022718 | 23.045 | No |
| rs117393687 | 11 | 114581118 | G/A | -0.054465 | 0.011801 | 0.047591 | 0.023312 | 0.059974 | 0.021189 | 0.001771 | 0.040582 | -0.068115 | 0.078670 | 0.098616 | 0.071731 | 21.301 | No |
| rs872087 | 12 | 63394100 | T/A | -0.018055 | 0.003626 | 0.024798 | 0.007163 | 0.008989 | 0.006519 | 0.031467 | 0.012532 | -0.035741 | 0.024589 | -0.023971 | 0.022376 | 24.794 | No |
| rs71427514 | 13 | 91932947 | G/A | -0.048081 | 0.010091 | 0.040443 | 0.019912 | 0.049607 | 0.018802 | -0.034610 | 0.034325 | 0.101713 | 0.067670 | -0.051222 | 0.064239 | 22.703 | No |
| rs80294091 | 16 | 52456796 | G/C | -0.050219 | 0.010829 | 0.050196 | 0.021760 | 0.040477 | 0.020447 | 0.033215 | 0.037143 | 0.003775 | 0.075185 | -0.109383 | 0.070110 | 21.506 | No |
| rs9912591 | 17 | 13935941 | C/T | -0.019064 | 0.003912 | 0.021962 | 0.007932 | 0.015448 | 0.007275 | 0.004560 | 0.013532 | -0.006388 | 0.027083 | 0.008431 | 0.024791 | 23.748 | No |
| rs4968915 | 17 | 66660349 | A/G | 0.016861 | 0.003656 | -0.020723 | 0.007411 | -0.013633 | 0.006761 | 0.016373 | 0.012695 | -0.018855 | 0.025578 | -0.021571 | 0.023227 | 21.269 | No |
| rs77785229 | 18 | 44010734 | T/G | -0.050548 | 0.010396 | 0.084925 | 0.021511 | 0.020669 | 0.020400 | -0.066702 | 0.035695 | 0.104710 | 0.073758 | 0.010329 | 0.069466 | 23.642 | No |
| rs4801181 | 19 | 57193607 | G/C | 0.023202 | 0.004855 | -0.031991 | 0.009937 | -0.012474 | 0.009152 | 0.000704 | 0.016863 | 0.026832 | 0.034117 | -0.021040 | 0.031365 | 22.839 | No |

**Table S536:** Migraine $\rightarrow$ Non-HDL cholesterol (12 SNPs, 0 at the stricter selection threshold)

| | | | | Exposure | | | | | | Outcome | | | | | | | |
|---|---|---|---|---|---|---|---|---|---|---|---|---|---|---|---|---|---|
| SNP | Chr | Position (bp) | EA/OA | $\hat{\gamma}_o$ | SE | $\hat{\gamma}_f$ | SE | $\hat{\gamma}_m$ | SE | $\hat{\beta}_o$ | SE | $\hat{\beta}_f$ | SE | $\hat{\beta}_m$ | SE | $F$ | Strict |
| rs17445317 | 2 | 32985309 | A/G | -0.064754 | 0.013747 | 0.081157 | 0.026258 | 0.054033 | 0.024507 | 0.017212 | 0.043686 | 0.028719 | 0.083416 | -0.046305 | 0.078955 | 22.188 | No |
| rs13098440 | 3 | 170539535 | T/G | -0.020117 | 0.004317 | 0.019367 | 0.008645 | 0.017114 | 0.007931 | 0.021561 | 0.013666 | -0.027617 | 0.027602 | -0.037153 | 0.025355 | 21.715 | No |
| rs62313361 | 4 | 73650740 | T/C | -0.020532 | 0.004326 | 0.022096 | 0.008796 | 0.011808 | 0.008145 | -0.014841 | 0.013787 | -0.025939 | 0.028300 | 0.065855 | 0.026248 | 22.526 | No |
| rs9492195 | 6 | 129337036 | G/A | -0.016874 | 0.003515 | 0.021435 | 0.007109 | 0.011442 | 0.006620 | 0.001721 | 0.011176 | 0.009464 | 0.022641 | -0.017051 | 0.021172 | 23.045 | No |
| rs117393687 | 11 | 114581118 | G/A | -0.054465 | 0.011801 | 0.047591 | 0.023312 | 0.059974 | 0.021189 | 0.084558 | 0.037550 | -0.154876 | 0.075172 | -0.015171 | 0.068295 | 21.301 | No |
| rs872087 | 12 | 63394100 | T/A | -0.018055 | 0.003626 | 0.024798 | 0.007163 | 0.008989 | 0.006519 | 0.001744 | 0.011443 | -0.025632 | 0.022849 | 0.012039 | 0.020903 | 24.794 | No |
| rs71427514 | 13 | 91932947 | G/A | -0.048081 | 0.010091 | 0.040443 | 0.019912 | 0.049607 | 0.018802 | -0.006470 | 0.031996 | 0.080823 | 0.064102 | -0.072493 | 0.060322 | 22.703 | No |
| rs80294091 | 16 | 52456796 | G/C | -0.050219 | 0.010829 | 0.050196 | 0.021760 | 0.040477 | 0.020447 | 0.002630 | 0.034482 | -0.018451 | 0.069453 | -0.006138 | 0.064672 | 21.506 | No |
| rs9912591 | 17 | 13935941 | C/T | -0.019064 | 0.003912 | 0.021962 | 0.007932 | 0.015448 | 0.007275 | -0.006665 | 0.012378 | -0.046476 | 0.025321 | 0.059764 | 0.023192 | 23.748 | No |
| rs4968915 | 17 | 66660349 | A/G | 0.016861 | 0.003656 | -0.020723 | 0.007411 | -0.013633 | 0.006761 | -0.011899 | 0.011594 | 0.033597 | 0.023668 | -0.031510 | 0.021675 | 21.269 | No |
| rs77785229 | 18 | 44010734 | T/G | -0.050548 | 0.010396 | 0.084925 | 0.021511 | 0.020669 | 0.020400 | -0.006291 | 0.033042 | -0.031044 | 0.068935 | 0.039838 | 0.065572 | 23.642 | No |
| rs4801181 | 19 | 57193607 | G/C | 0.023202 | 0.004855 | -0.031991 | 0.009937 | -0.012474 | 0.009152 | -0.027891 | 0.015385 | 0.034059 | 0.031697 | 0.016955 | 0.029144 | 22.839 | No |

**Table S537:** Migraine $\rightarrow$ Number of children (12 SNPs, 0 at the stricter selection threshold)

| | | | | Exposure | | | | | | Outcome | | | | | | | |
|---|---|---|---|---|---|---|---|---|---|---|---|---|---|---|---|---|---|
| SNP | Chr | Position (bp) | EA/OA | $\hat{\gamma}_o$ | SE | $\hat{\gamma}_f$ | SE | $\hat{\gamma}_m$ | SE | $\hat{\beta}_o$ | SE | $\hat{\beta}_f$ | SE | $\hat{\beta}_m$ | SE | $F$ | Strict |
| rs17445317 | 2 | 32985309 | A/G | -0.064754 | 0.013747 | 0.081157 | 0.026258 | 0.054033 | 0.024507 | -0.012256 | 0.042374 | -0.074591 | 0.081105 | 0.084336 | 0.076102 | 22.188 | No |
| rs13098440 | 3 | 170539535 | T/G | -0.020117 | 0.004317 | 0.019367 | 0.008645 | 0.017114 | 0.007931 | 0.001862 | 0.013438 | 0.027061 | 0.026965 | -0.026830 | 0.024744 | 21.715 | No |
| rs62313361 | 4 | 73650740 | T/C | -0.020532 | 0.004326 | 0.022096 | 0.008796 | 0.011808 | 0.008145 | -0.008881 | 0.013479 | -0.015676 | 0.027490 | 0.036861 | 0.025459 | 22.526 | No |
| rs9492195 | 6 | 129337036 | G/A | -0.016874 | 0.003515 | 0.021435 | 0.007109 | 0.011442 | 0.006620 | -0.009151 | 0.010941 | 0.024564 | 0.022141 | 0.000119 | 0.020644 | 23.045 | No |
| rs117393687 | 11 | 114581118 | G/A | -0.054465 | 0.011801 | 0.047591 | 0.023312 | 0.059974 | 0.021189 | -0.008651 | 0.036643 | -0.010148 | 0.072826 | 0.018321 | 0.066387 | 21.301 | No |
| rs872087 | 12 | 63394100 | T/A | -0.018055 | 0.003626 | 0.024798 | 0.007163 | 0.008989 | 0.006519 | -0.011444 | 0.011251 | 0.035791 | 0.022379 | -0.010854 | 0.020363 | 24.794 | No |
| rs71427514 | 13 | 91932947 | G/A | -0.048081 | 0.010091 | 0.040443 | 0.019912 | 0.049607 | 0.018802 | -0.008270 | 0.031365 | 0.079418 | 0.061827 | -0.053957 | 0.058673 | 22.703 | No |
| rs80294091 | 16 | 52456796 | G/C | -0.050219 | 0.010829 | 0.050196 | 0.021760 | 0.040477 | 0.020447 | -0.000427 | 0.033714 | 0.008344 | 0.067904 | -0.022480 | 0.063698 | 21.506 | No |
| rs9912591 | 17 | 13935941 | C/T | -0.019064 | 0.003912 | 0.021962 | 0.007932 | 0.015448 | 0.007275 | 0.000088 | 0.012173 | 0.037282 | 0.024765 | -0.034164 | 0.022689 | 23.748 | No |
| rs4968915 | 17 | 66660349 | A/G | 0.016861 | 0.003656 | -0.020723 | 0.007411 | -0.013633 | 0.006761 | 0.015140 | 0.011380 | -0.020265 | 0.023159 | -0.011166 | 0.021138 | 21.269 | No |
| rs77785229 | 18 | 44010734 | T/G | -0.050548 | 0.010396 | 0.084925 | 0.021511 | 0.020669 | 0.020400 | -0.001847 | 0.032214 | 0.029591 | 0.067492 | -0.013424 | 0.063698 | 23.642 | No |
| rs4801181 | 19 | 57193607 | G/C | 0.023202 | 0.004855 | -0.031991 | 0.009937 | -0.012474 | 0.009152 | 0.021709 | 0.015109 | 0.031760 | 0.030948 | -0.066856 | 0.028520 | 22.839 | No |

**Table S538:** Migraine $\rightarrow$ Self-rated health (12 SNPs, 0 at the stricter selection threshold)

| | | | | Exposure | | | | | | Outcome | | | | | | | |
|---|---|---|---|---|---|---|---|---|---|---|---|---|---|---|---|---|---|
| SNP | Chr | Position (bp) | EA/OA | $\hat{\gamma}_o$ | SE | $\hat{\gamma}_f$ | SE | $\hat{\gamma}_m$ | SE | $\hat{\beta}_o$ | SE | $\hat{\beta}_f$ | SE | $\hat{\beta}_m$ | SE | $F$ | Strict |
| rs17445317 | 2 | 32985309 | A/G | -0.064754 | 0.013747 | 0.081157 | 0.026258 | 0.054033 | 0.024507 | -0.042093 | 0.042702 | -0.038211 | 0.081551 | 0.106222 | 0.076502 | 22.188 | No |
| rs13098440 | 3 | 170539535 | T/G | -0.020117 | 0.004317 | 0.019367 | 0.008645 | 0.017114 | 0.007931 | -0.000119 | 0.013489 | 0.001143 | 0.027036 | -0.015154 | 0.024821 | 21.715 | No |
| rs62313361 | 4 | 73650740 | T/C | -0.020532 | 0.004326 | 0.022096 | 0.008796 | 0.011808 | 0.008145 | 0.001638 | 0.013538 | -0.001827 | 0.027537 | -0.004412 | 0.025519 | 22.526 | No |
| rs9492195 | 6 | 129337036 | G/A | -0.016874 | 0.003515 | 0.021435 | 0.007109 | 0.011442 | 0.006620 | 0.030352 | 0.010994 | -0.031950 | 0.022216 | -0.012176 | 0.020728 | 23.045 | No |
| rs117393687 | 11 | 114581118 | G/A | -0.054465 | 0.011801 | 0.047591 | 0.023312 | 0.059974 | 0.021189 | 0.019345 | 0.036863 | -0.040225 | 0.073081 | 0.016814 | 0.066632 | 21.301 | No |
| rs872087 | 12 | 63394100 | T/A | -0.018055 | 0.003626 | 0.024798 | 0.007163 | 0.008989 | 0.006519 | -0.016275 | 0.011295 | 0.031638 | 0.022463 | -0.007661 | 0.020446 | 24.794 | No |
| rs71427514 | 13 | 91932947 | G/A | -0.048081 | 0.010091 | 0.040443 | 0.019912 | 0.049607 | 0.018802 | 0.026867 | 0.031498 | 0.016216 | 0.061926 | -0.076788 | 0.058938 | 22.703 | No |
| rs80294091 | 16 | 52456796 | G/C | -0.050219 | 0.010829 | 0.050196 | 0.021760 | 0.040477 | 0.020447 | -0.035410 | 0.033922 | 0.156768 | 0.068011 | -0.083772 | 0.063666 | 21.506 | No |
| rs9912591 | 17 | 13935941 | C/T | -0.019064 | 0.003912 | 0.021962 | 0.007932 | 0.015448 | 0.007275 | 0.002924 | 0.012214 | 0.000314 | 0.024836 | -0.002169 | 0.022766 | 23.748 | No |
| rs4968915 | 17 | 66660349 | A/G | 0.016861 | 0.003656 | -0.020723 | 0.007411 | -0.013633 | 0.006761 | 0.007775 | 0.011417 | -0.003680 | 0.023226 | -0.006121 | 0.021202 | 21.269 | No |
| rs77785229 | 18 | 44010734 | T/G | -0.050548 | 0.010396 | 0.084925 | 0.021511 | 0.020669 | 0.020400 | 0.025952 | 0.032425 | 0.043763 | 0.067540 | -0.066213 | 0.063765 | 23.642 | No |
| rs4801181 | 19 | 57193607 | G/C | 0.023202 | 0.004855 | -0.031991 | 0.009937 | -0.012474 | 0.009152 | 0.002743 | 0.015171 | 0.008843 | 0.031005 | -0.021500 | 0.028585 | 22.839 | No |

**Table S539:** Migraine $\rightarrow$ Subjective well-being (12 SNPs, 0 at the stricter selection threshold)

| | | | | Exposure | | | | | | Outcome | | | | | | | |
|---|---|---|---|---|---|---|---|---|---|---|---|---|---|---|---|---|---|
| SNP | Chr | Position (bp) | EA/OA | $\hat{\gamma}_o$ | SE | $\hat{\gamma}_f$ | SE | $\hat{\gamma}_m$ | SE | $\hat{\beta}_o$ | SE | $\hat{\beta}_f$ | SE | $\hat{\beta}_m$ | SE | $F$ | Strict |
| rs17445317 | 2 | 32985309 | A/G | -0.064754 | 0.013747 | 0.081157 | 0.026258 | 0.054033 | 0.024507 | -0.042756 | 0.066818 | 0.032044 | 0.135044 | 0.076916 | 0.123826 | 22.188 | No |
| rs13098440 | 3 | 170539535 | T/G | -0.020117 | 0.004317 | 0.019367 | 0.008645 | 0.017114 | 0.007931 | 0.045835 | 0.022027 | -0.158827 | 0.042741 | 0.070613 | 0.039096 | 21.715 | No |
| rs62313361 | 4 | 73650740 | T/C | -0.020532 | 0.004326 | 0.022096 | 0.008796 | 0.011808 | 0.008145 | -0.011551 | 0.021842 | -0.030626 | 0.043847 | 0.056305 | 0.041207 | 22.526 | No |
| rs9492195 | 6 | 129337036 | G/A | -0.016874 | 0.003515 | 0.021435 | 0.007109 | 0.011442 | 0.006620 | -0.002104 | 0.017684 | -0.013297 | 0.034825 | 0.019240 | 0.032742 | 23.045 | No |
| rs117393687 | 11 | 114581118 | G/A | -0.054465 | 0.011801 | 0.047591 | 0.023312 | 0.059974 | 0.021189 | 0.161874 | 0.060539 | -0.212546 | 0.114601 | -0.083821 | 0.098939 | 21.301 | No |
| rs872087 | 12 | 63394100 | T/A | -0.018055 | 0.003626 | 0.024798 | 0.007163 | 0.008989 | 0.006519 | 0.021496 | 0.018110 | 0.011637 | 0.035584 | -0.056457 | 0.032554 | 24.794 | No |
| rs71427514 | 13 | 91932947 | G/A | -0.048081 | 0.010091 | 0.040443 | 0.019912 | 0.049607 | 0.018802 | -0.013090 | 0.051195 | -0.067617 | 0.097127 | 0.095725 | 0.091588 | 22.703 | No |
| rs80294091 | 16 | 52456796 | G/C | -0.050219 | 0.010829 | 0.050196 | 0.021760 | 0.040477 | 0.020447 | -0.041642 | 0.053727 | -0.061409 | 0.107656 | 0.125078 | 0.104234 | 21.506 | No |
| rs9912591 | 17 | 13935941 | C/T | -0.019064 | 0.003912 | 0.021962 | 0.007932 | 0.015448 | 0.007275 | -0.008388 | 0.019745 | -0.031688 | 0.039564 | 0.038591 | 0.036557 | 23.748 | No |
| rs4968915 | 17 | 66660349 | A/G | 0.016861 | 0.003656 | -0.020723 | 0.007411 | -0.013633 | 0.006761 | -0.004134 | 0.018462 | 0.003993 | 0.037058 | 0.001623 | 0.034361 | 21.269 | No |
| rs77785229 | 18 | 44010734 | T/G | -0.050548 | 0.010396 | 0.084925 | 0.021511 | 0.020669 | 0.020400 | 0.030384 | 0.051281 | 0.188526 | 0.109701 | -0.210258 | 0.106410 | 23.642 | No |
| rs4801181 | 19 | 57193607 | G/C | 0.023202 | 0.004855 | -0.031991 | 0.009937 | -0.012474 | 0.009152 | 0.018662 | 0.024748 | 0.004964 | 0.049655 | -0.048748 | 0.045450 | 22.839 | No |

**Table S540:** Migraine $\rightarrow$ Systolic blood pressure (12 SNPs, 0 at the stricter selection threshold)

| | | | | Exposure | | | | | | Outcome | | | | | | | |
|---|---|---|---|---|---|---|---|---|---|---|---|---|---|---|---|---|---|
| SNP | Chr | Position (bp) | EA/OA | $\hat{\gamma}_o$ | SE | $\hat{\gamma}_f$ | SE | $\hat{\gamma}_m$ | SE | $\hat{\beta}_o$ | SE | $\hat{\beta}_f$ | SE | $\hat{\beta}_m$ | SE | $F$ | Strict |
| rs17445317 | 2 | 32985309 | A/G | -0.064754 | 0.013747 | 0.081157 | 0.026258 | 0.054033 | 0.024507 | 0.016494 | 0.042838 | 0.012421 | 0.081927 | -0.030669 | 0.076971 | 22.188 | No |
| rs13098440 | 3 | 170539535 | T/G | -0.020117 | 0.004317 | 0.019367 | 0.008645 | 0.017114 | 0.007931 | 0.017312 | 0.013450 | -0.040373 | 0.027157 | 0.011925 | 0.024938 | 21.715 | No |
| rs62313361 | 4 | 73650740 | T/C | -0.020532 | 0.004326 | 0.022096 | 0.008796 | 0.011808 | 0.008145 | 0.014563 | 0.013540 | -0.018483 | 0.027771 | -0.028579 | 0.025752 | 22.526 | No |
| rs9492195 | 6 | 129337036 | G/A | -0.016874 | 0.003515 | 0.021435 | 0.007109 | 0.011442 | 0.006620 | -0.021064 | 0.010989 | 0.008923 | 0.022328 | 0.020479 | 0.020842 | 23.045 | No |
| rs117393687 | 11 | 114581118 | G/A | -0.054465 | 0.011801 | 0.047591 | 0.023312 | 0.059974 | 0.021189 | 0.093630 | 0.036776 | -0.113663 | 0.073160 | -0.074271 | 0.066862 | 21.301 | No |
| rs872087 | 12 | 63394100 | T/A | -0.018055 | 0.003626 | 0.024798 | 0.007163 | 0.008989 | 0.006519 | 0.012270 | 0.011247 | -0.014772 | 0.022529 | -0.006205 | 0.020537 | 24.794 | No |
| rs71427514 | 13 | 91932947 | G/A | -0.048081 | 0.010091 | 0.040443 | 0.019912 | 0.049607 | 0.018802 | 0.004053 | 0.031441 | -0.004111 | 0.062516 | 0.001226 | 0.059231 | 22.703 | No |
| rs80294091 | 16 | 52456796 | G/C | -0.050219 | 0.010829 | 0.050196 | 0.021760 | 0.040477 | 0.020447 | 0.022252 | 0.033947 | 0.020836 | 0.068551 | -0.044808 | 0.064129 | 21.506 | No |
| rs9912591 | 17 | 13935941 | C/T | -0.019064 | 0.003912 | 0.021962 | 0.007932 | 0.015448 | 0.007275 | 0.014950 | 0.012162 | 0.005192 | 0.024905 | -0.029132 | 0.022849 | 23.748 | No |
| rs4968915 | 17 | 66660349 | A/G | 0.016861 | 0.003656 | -0.020723 | 0.007411 | -0.013633 | 0.006761 | -0.013252 | 0.011381 | 0.022908 | 0.023362 | -0.000263 | 0.021339 | 21.269 | No |
| rs77785229 | 18 | 44010734 | T/G | -0.050548 | 0.010396 | 0.084925 | 0.021511 | 0.020669 | 0.020400 | -0.008603 | 0.032445 | 0.058029 | 0.067948 | -0.049987 | 0.064429 | 23.642 | No |
| rs4801181 | 19 | 57193607 | G/C | 0.023202 | 0.004855 | -0.031991 | 0.009937 | -0.012474 | 0.009152 | -0.016436 | 0.015124 | 0.006008 | 0.031232 | 0.035685 | 0.028793 | 22.839 | No |

### Morningness

**Table S541:** Morningness → Age at first birth (8 SNPs, 0 at the stricter selection threshold)

| | | | | Exposure | | | | | | Outcome | | | | | | | |
|---|---|---|---|---|---|---|---|---|---|---|---|---|---|---|---|---|---|
| SNP | Chr | Position (bp) | EA/OA | $\hat{\gamma}_o$ | SE | $\hat{\gamma}_f$ | SE | $\hat{\gamma}_m$ | SE | $\hat{\beta}_o$ | SE | $\hat{\beta}_f$ | SE | $\hat{\beta}_m$ | SE | $F$ | Strict |
| rs56293692 | 2 | 106069656 | G/A | 0.048401 | 0.010505 | -0.060203 | 0.020740 | -0.031660 | 0.019197 | 0.008281 | 0.016173 | -0.033994 | 0.032861 | 0.019952 | 0.030198 | 21.228 | No |
| rs10206678 | 2 | 107484852 | G/C | -0.058844 | 0.011970 | 0.066161 | 0.023865 | 0.038179 | 0.021795 | 0.000272 | 0.018456 | 0.002036 | 0.038239 | -0.016508 | 0.034630 | 24.167 | No |
| rs76586075 | 6 | 150603402 | G/A | 0.119856 | 0.025678 | -0.125922 | 0.051522 | -0.100575 | 0.047690 | -0.022219 | 0.039123 | -0.012404 | 0.081440 | 0.046920 | 0.075739 | 21.787 | No |
| rs1229690 | 7 | 26474676 | A/C | -0.049987 | 0.010737 | 0.089337 | 0.021698 | 0.007878 | 0.020221 | 0.027479 | 0.016386 | -0.039754 | 0.033976 | -0.014908 | 0.031679 | 21.674 | No |
| rs10757259 | 9 | 2198033 | A/C | -0.053577 | 0.011545 | 0.082256 | 0.023301 | 0.018764 | 0.021616 | 0.000814 | 0.017599 | -0.035127 | 0.037568 | 0.019229 | 0.035036 | 21.536 | No |
| rs10977060 | 9 | 8410813 | C/T | 0.049871 | 0.010656 | -0.053360 | 0.020933 | -0.027211 | 0.018965 | 0.009342 | 0.016319 | 0.021290 | 0.032934 | -0.046791 | 0.029686 | 21.903 | No |
| rs3758398 | 10 | 45477080 | C/T | -0.063141 | 0.012876 | 0.072923 | 0.025547 | 0.062781 | 0.023689 | 0.002709 | 0.019532 | -0.065273 | 0.039644 | 0.074512 | 0.037055 | 24.047 | No |
| rs2213429 | 22 | 37217172 | T/C | -0.066074 | 0.013946 | 0.058923 | 0.027964 | 0.060653 | 0.025761 | 0.019869 | 0.021261 | -0.019852 | 0.044126 | -0.017669 | 0.040664 | 22.447 | No |

**Table S542:** Morningness → Age at menarche (8 SNPs, 0 at the stricter selection threshold)

| | | | | Exposure | | | | | | Outcome | | | | | | | |
|---|---|---|---|---|---|---|---|---|---|---|---|---|---|---|---|---|---|
| SNP | Chr | Position (bp) | EA/OA | $\hat{\gamma}_o$ | SE | $\hat{\gamma}_f$ | SE | $\hat{\gamma}_m$ | SE | $\hat{\beta}_o$ | SE | $\hat{\beta}_f$ | SE | $\hat{\beta}_m$ | SE | $F$ | Strict |
| rs56293692 | 2 | 106069656 | G/A | 0.048401 | 0.010505 | -0.060203 | 0.020740 | -0.031660 | 0.019197 | 0.006708 | 0.013823 | -0.026798 | 0.026878 | 0.010752 | 0.024649 | 21.228 | No |
| rs10206678 | 2 | 107484852 | G/C | -0.058844 | 0.011970 | 0.066161 | 0.023865 | 0.038179 | 0.021795 | -0.019425 | 0.015746 | 0.004013 | 0.031135 | 0.031640 | 0.028198 | 24.167 | No |
| rs76586075 | 6 | 150603402 | G/A | 0.119856 | 0.025678 | -0.125922 | 0.051522 | -0.100575 | 0.047690 | -0.029067 | 0.033705 | 0.032047 | 0.067690 | 0.044925 | 0.061496 | 21.787 | No |
| rs1229690 | 7 | 26474676 | A/C | -0.049987 | 0.010737 | 0.089337 | 0.021698 | 0.007878 | 0.020221 | 0.011892 | 0.014167 | -0.006000 | 0.028231 | -0.021506 | 0.026153 | 21.674 | No |
| rs10757259 | 9 | 2198033 | A/C | -0.053577 | 0.011545 | 0.082256 | 0.023301 | 0.018764 | 0.021616 | -0.016473 | 0.015131 | 0.002397 | 0.030532 | 0.016849 | 0.028385 | 21.536 | No |
| rs10977060 | 9 | 8410813 | C/T | 0.049871 | 0.010656 | -0.053360 | 0.020933 | -0.027211 | 0.018965 | 0.004122 | 0.013936 | -0.007034 | 0.027111 | -0.006343 | 0.024342 | 21.903 | No |
| rs3758398 | 10 | 45477080 | C/T | -0.063141 | 0.012876 | 0.072923 | 0.025547 | 0.062781 | 0.023689 | -0.019518 | 0.016823 | 0.027779 | 0.032492 | 0.013926 | 0.029988 | 24.047 | No |
| rs2213429 | 22 | 37217172 | T/C | -0.066074 | 0.013946 | 0.058923 | 0.027964 | 0.060653 | 0.025761 | 0.036087 | 0.018232 | -0.032225 | 0.036264 | -0.019063 | 0.033311 | 22.447 | No |

**Table S543:** Morningness → Asthma (8 SNPs, 0 at the stricter selection threshold)

| | | | | Exposure | | | | | | Outcome | | | | | | | |
|---|---|---|---|---|---|---|---|---|---|---|---|---|---|---|---|---|---|
| SNP | Chr | Position (bp) | EA/OA | $\hat{\gamma}_o$ | SE | $\hat{\gamma}_f$ | SE | $\hat{\gamma}_m$ | SE | $\hat{\beta}_o$ | SE | $\hat{\beta}_f$ | SE | $\hat{\beta}_m$ | SE | $F$ | Strict |
| rs56293692 | 2 | 106069656 | G/A | 0.048401 | 0.010505 | -0.060203 | 0.020740 | -0.031660 | 0.019197 | 0.002335 | 0.003891 | 0.004498 | 0.007672 | -0.010408 | 0.007099 | 21.228 | No |
| rs10206678 | 2 | 107484852 | G/C | -0.058844 | 0.011970 | 0.066161 | 0.023865 | 0.038179 | 0.021795 | 0.001323 | 0.004438 | 0.001918 | 0.008840 | -0.004610 | 0.008075 | 24.167 | No |
| rs76586075 | 6 | 150603402 | G/A | 0.119856 | 0.025678 | -0.125922 | 0.051522 | -0.100575 | 0.047690 | 0.011305 | 0.009526 | 0.012155 | 0.019051 | -0.029334 | 0.017648 | 21.787 | No |
| rs1229690 | 7 | 26474676 | A/C | -0.049987 | 0.010737 | 0.089337 | 0.021698 | 0.007878 | 0.020221 | 0.002859 | 0.003976 | -0.007004 | 0.008019 | 0.004485 | 0.007472 | 21.674 | No |
| rs10757259 | 9 | 2198033 | A/C | -0.053577 | 0.011545 | 0.082256 | 0.023301 | 0.018764 | 0.021616 | -0.013015 | 0.004280 | 0.008066 | 0.008623 | 0.017412 | 0.007999 | 21.536 | No |
| rs10977060 | 9 | 8410813 | C/T | 0.049871 | 0.010656 | -0.053360 | 0.020933 | -0.027211 | 0.018965 | -0.001175 | 0.003956 | 0.016447 | 0.007749 | -0.009663 | 0.007017 | 21.903 | No |
| rs3758398 | 10 | 45477080 | C/T | -0.063141 | 0.012876 | 0.072923 | 0.025547 | 0.062781 | 0.023689 | 0.002652 | 0.004771 | 0.008310 | 0.009438 | -0.009291 | 0.008755 | 24.047 | No |
| rs2213429 | 22 | 37217172 | T/C | -0.066074 | 0.013946 | 0.058923 | 0.027964 | 0.060653 | 0.025761 | 0.005704 | 0.005174 | -0.020153 | 0.010365 | 0.012137 | 0.009552 | 22.447 | No |

**Table S544:** Morningness → BMI (8 SNPs, 0 at the stricter selection threshold)

| | | | | Exposure | | | | | | Outcome | | | | | | | |
|---|---|---|---|---|---|---|---|---|---|---|---|---|---|---|---|---|---|
| SNP | Chr | Position (bp) | EA/OA | $\hat{\gamma}_o$ | SE | $\hat{\gamma}_f$ | SE | $\hat{\gamma}_m$ | SE | $\hat{\beta}_o$ | SE | $\hat{\beta}_f$ | SE | $\hat{\beta}_m$ | SE | $F$ | Strict |
| rs56293692 | 2 | 106069656 | G/A | 0.048401 | 0.010505 | -0.060203 | 0.020740 | -0.031660 | 0.019197 | 0.003381 | 0.010110 | 0.015755 | 0.020050 | -0.026739 | 0.018592 | 21.228 | No |
| rs10206678 | 2 | 107484852 | G/C | -0.058844 | 0.011970 | 0.066161 | 0.023865 | 0.038179 | 0.021795 | -0.006378 | 0.011470 | 0.028882 | 0.023027 | -0.019146 | 0.021073 | 24.167 | No |
| rs76586075 | 6 | 150603402 | G/A | 0.119856 | 0.025678 | -0.125922 | 0.051522 | -0.100575 | 0.047690 | 0.034254 | 0.024704 | 0.033672 | 0.049767 | -0.083997 | 0.046087 | 21.787 | No |
| rs1229690 | 7 | 26474676 | A/C | -0.049987 | 0.010737 | 0.089337 | 0.021698 | 0.007878 | 0.020221 | 0.000159 | 0.010331 | 0.024527 | 0.020998 | -0.011380 | 0.019595 | 21.674 | No |
| rs10757259 | 9 | 2198033 | A/C | -0.053577 | 0.011545 | 0.082256 | 0.023301 | 0.018764 | 0.021616 | -0.001483 | 0.011118 | -0.023630 | 0.022536 | 0.005894 | 0.020927 | 21.536 | No |
| rs10977060 | 9 | 8410813 | C/T | 0.049871 | 0.010656 | -0.053360 | 0.020933 | -0.027211 | 0.018965 | 0.009785 | 0.010169 | -0.000699 | 0.020177 | -0.022210 | 0.018339 | 21.903 | No |
| rs3758398 | 10 | 45477080 | C/T | -0.063141 | 0.012876 | 0.072923 | 0.025547 | 0.062781 | 0.023689 | 0.001950 | 0.012390 | -0.006890 | 0.024709 | 0.004517 | 0.022945 | 24.047 | No |
| rs2213429 | 22 | 37217172 | T/C | -0.066074 | 0.013946 | 0.058923 | 0.027964 | 0.060653 | 0.025761 | -0.008591 | 0.013353 | -0.012247 | 0.027027 | 0.020180 | 0.024949 | 22.447 | No |

**Table S545:** Morningness → Cigarettes per day (8 SNPs, 0 at the stricter selection threshold)

| | | | | Exposure | | | | | | Outcome | | | | | | | |
|---|---|---|---|---|---|---|---|---|---|---|---|---|---|---|---|---|---|
| SNP | Chr | Position (bp) | EA/OA | $\hat{\gamma}_o$ | SE | $\hat{\gamma}_f$ | SE | $\hat{\gamma}_m$ | SE | $\hat{\beta}_o$ | SE | $\hat{\beta}_f$ | SE | $\hat{\beta}_m$ | SE | $F$ | Strict |
| rs56293692 | 2 | 106069656 | G/A | 0.048401 | 0.010505 | -0.060203 | 0.020740 | -0.031660 | 0.019197 | -0.007147 | 0.018871 | 0.040536 | 0.038708 | -0.018324 | 0.035788 | 21.228 | No |
| rs10206678 | 2 | 107484852 | G/C | -0.058844 | 0.011970 | 0.066161 | 0.023865 | 0.038179 | 0.021795 | -0.004558 | 0.021501 | 0.044244 | 0.045081 | -0.037305 | 0.041765 | 24.167 | No |
| rs76586075 | 6 | 150603402 | G/A | 0.119856 | 0.025678 | -0.125922 | 0.051522 | -0.100575 | 0.047690 | 0.053542 | 0.046389 | 0.027229 | 0.096387 | -0.125815 | 0.090486 | 21.787 | No |
| rs1229690 | 7 | 26474676 | A/C | -0.049987 | 0.010737 | 0.089337 | 0.021698 | 0.007878 | 0.020221 | 0.023876 | 0.019255 | -0.013684 | 0.041259 | -0.038111 | 0.038630 | 21.674 | No |
| rs10757259 | 9 | 2198033 | A/C | -0.053577 | 0.011545 | 0.082256 | 0.023301 | 0.018764 | 0.021616 | -0.041471 | 0.020726 | 0.056145 | 0.044239 | 0.013931 | 0.040793 | 21.536 | No |
| rs10977060 | 9 | 8410813 | C/T | 0.049871 | 0.010656 | -0.053360 | 0.020933 | -0.027211 | 0.018965 | 0.007005 | 0.019156 | -0.061548 | 0.039997 | 0.045002 | 0.036215 | 21.903 | No |
| rs3758398 | 10 | 45477080 | C/T | -0.063141 | 0.012876 | 0.072923 | 0.025547 | 0.062781 | 0.023689 | -0.043319 | 0.023227 | 0.064663 | 0.048167 | 0.013155 | 0.044401 | 24.047 | No |
| rs2213429 | 22 | 37217172 | T/C | -0.066074 | 0.013946 | 0.058923 | 0.027964 | 0.060653 | 0.025761 | 0.008398 | 0.025318 | -0.100810 | 0.053956 | 0.070193 | 0.050407 | 22.447 | No |

**Table S546:** Morningness → Cognitive performance (8 SNPs, 0 at the stricter selection threshold)

| | | | | Exposure | | | | | | Outcome | | | | | | | |
|---|---|---|---|---|---|---|---|---|---|---|---|---|---|---|---|---|---|
| SNP | Chr | Position (bp) | EA/OA | $\hat{\gamma}_o$ | SE | $\hat{\gamma}_f$ | SE | $\hat{\gamma}_m$ | SE | $\hat{\beta}_o$ | SE | $\hat{\beta}_f$ | SE | $\hat{\beta}_m$ | SE | $F$ | Strict |
| rs56293692 | 2 | 106069656 | G/A | 0.048401 | 0.010505 | -0.060203 | 0.020740 | -0.031660 | 0.019197 | 0.013948 | 0.016249 | -0.028131 | 0.031809 | -0.004563 | 0.029892 | 21.228 | No |
| rs10206678 | 2 | 107484852 | G/C | -0.058844 | 0.011970 | 0.066161 | 0.023865 | 0.038179 | 0.021795 | 0.019554 | 0.018552 | -0.033004 | 0.036254 | 0.000649 | 0.033361 | 24.167 | No |
| rs76586075 | 6 | 150603402 | G/A | 0.119856 | 0.025678 | -0.125922 | 0.051522 | -0.100575 | 0.047690 | -0.004735 | 0.039999 | 0.105292 | 0.077383 | -0.088207 | 0.072559 | 21.787 | No |
| rs1229690 | 7 | 26474676 | A/C | -0.049987 | 0.010737 | 0.089337 | 0.021698 | 0.007878 | 0.020221 | 0.006538 | 0.016690 | -0.036524 | 0.033275 | 0.020927 | 0.031066 | 21.674 | No |
| rs10757259 | 9 | 2198033 | A/C | -0.053577 | 0.011545 | 0.082256 | 0.023301 | 0.018764 | 0.021616 | 0.006456 | 0.017887 | -0.025895 | 0.035643 | 0.008843 | 0.033330 | 21.536 | No |
| rs10977060 | 9 | 8410813 | C/T | 0.049871 | 0.010656 | -0.053360 | 0.020933 | -0.027211 | 0.018965 | -0.001028 | 0.016584 | -0.030487 | 0.031881 | 0.030168 | 0.029321 | 21.903 | No |
| rs3758398 | 10 | 45477080 | C/T | -0.063141 | 0.012876 | 0.072923 | 0.025547 | 0.062781 | 0.023689 | -0.014196 | 0.020039 | -0.003598 | 0.038748 | 0.026212 | 0.036241 | 24.047 | No |
| rs2213429 | 22 | 37217172 | T/C | -0.066074 | 0.013946 | 0.058923 | 0.027964 | 0.060653 | 0.025761 | 0.018066 | 0.021247 | -0.049113 | 0.042936 | 0.026159 | 0.039647 | 22.447 | No |

**Table S547:** Morningness → Depressive symptoms (8 SNPs, 0 at the stricter selection threshold)

| | | | | Exposure | | | | | | Outcome | | | | | | | |
|---|---|---|---|---|---|---|---|---|---|---|---|---|---|---|---|---|---|
| SNP | Chr | Position (bp) | EA/OA | $\hat{\gamma}_o$ | SE | $\hat{\gamma}_f$ | SE | $\hat{\gamma}_m$ | SE | $\hat{\beta}_o$ | SE | $\hat{\beta}_f$ | SE | $\hat{\beta}_m$ | SE | $F$ | Strict |
| rs56293692 | 2 | 106069656 | G/A | 0.048401 | 0.010505 | -0.060203 | 0.020740 | -0.031660 | 0.019197 | 0.006196 | 0.010834 | -0.006794 | 0.021327 | 0.000322 | 0.019688 | 21.228 | No |
| rs10206678 | 2 | 107484852 | G/C | -0.058844 | 0.011970 | 0.066161 | 0.023865 | 0.038179 | 0.021795 | -0.004081 | 0.012351 | -0.032939 | 0.024537 | 0.038128 | 0.022421 | 24.167 | No |
| rs76586075 | 6 | 150603402 | G/A | 0.119856 | 0.025678 | -0.125922 | 0.051522 | -0.100575 | 0.047690 | -0.032178 | 0.026423 | 0.046497 | 0.052853 | 0.012924 | 0.049007 | 21.787 | No |
| rs1229690 | 7 | 26474676 | A/C | -0.049987 | 0.010737 | 0.089337 | 0.021698 | 0.007878 | 0.020221 | -0.005719 | 0.011043 | -0.021271 | 0.022312 | 0.026136 | 0.020805 | 21.674 | No |
| rs10757259 | 9 | 2198033 | A/C | -0.053577 | 0.011545 | 0.082256 | 0.023301 | 0.018764 | 0.021616 | 0.022245 | 0.011880 | -0.011572 | 0.023875 | -0.021484 | 0.022172 | 21.536 | No |
| rs10977060 | 9 | 8410813 | C/T | 0.049871 | 0.010656 | -0.053360 | 0.020933 | -0.027211 | 0.018965 | -0.002234 | 0.010994 | -0.030145 | 0.021539 | 0.032871 | 0.019521 | 21.903 | No |
| rs3758398 | 10 | 45477080 | C/T | -0.063141 | 0.012876 | 0.072923 | 0.025547 | 0.062781 | 0.023689 | -0.004563 | 0.013267 | 0.027312 | 0.026259 | -0.019656 | 0.024384 | 24.047 | No |
| rs2213429 | 22 | 37217172 | T/C | -0.066074 | 0.013946 | 0.058923 | 0.027964 | 0.060653 | 0.025761 | 0.014164 | 0.014378 | -0.011269 | 0.028696 | -0.023453 | 0.026472 | 22.447 | No |

**Table S548:** Morningness → Diastolic blood pressure (8 SNPs, 0 at the stricter selection threshold)

| | | | | Exposure | | | | | | Outcome | | | | | | | |
|---|---|---|---|---|---|---|---|---|---|---|---|---|---|---|---|---|---|
| SNP | Chr | Position (bp) | EA/OA | $\hat{\gamma}_o$ | SE | $\hat{\gamma}_f$ | SE | $\hat{\gamma}_m$ | SE | $\hat{\beta}_o$ | SE | $\hat{\beta}_f$ | SE | $\hat{\beta}_m$ | SE | $F$ | Strict |
| rs56293692 | 2 | 106069656 | G/A | 0.048401 | 0.010505 | -0.060203 | 0.020740 | -0.031660 | 0.019197 | -0.000826 | 0.010435 | 0.004010 | 0.020775 | -0.001608 | 0.019248 | 21.228 | No |
| rs10206678 | 2 | 107484852 | G/C | -0.058844 | 0.011970 | 0.066161 | 0.023865 | 0.038179 | 0.021795 | -0.010345 | 0.011867 | 0.022293 | 0.023943 | -0.000058 | 0.021931 | 24.167 | No |
| rs76586075 | 6 | 150603402 | G/A | 0.119856 | 0.025678 | -0.125922 | 0.051522 | -0.100575 | 0.047690 | 0.030200 | 0.025555 | 0.087506 | 0.051581 | -0.144283 | 0.047802 | 21.787 | No |
| rs1229690 | 7 | 26474676 | A/C | -0.049987 | 0.010737 | 0.089337 | 0.021698 | 0.007878 | 0.020221 | -0.002023 | 0.010664 | -0.003355 | 0.021775 | 0.009141 | 0.020310 | 21.674 | No |
| rs10757259 | 9 | 2198033 | A/C | -0.053577 | 0.011545 | 0.082256 | 0.023301 | 0.018764 | 0.021616 | -0.010132 | 0.011486 | -0.014615 | 0.023395 | 0.014715 | 0.021711 | 21.536 | No |
| rs10977060 | 9 | 8410813 | C/T | 0.049871 | 0.010656 | -0.053360 | 0.020933 | -0.027211 | 0.018965 | -0.027765 | 0.010547 | 0.039310 | 0.020931 | 0.012319 | 0.019024 | 21.903 | No |
| rs3758398 | 10 | 45477080 | C/T | -0.063141 | 0.012876 | 0.072923 | 0.025547 | 0.062781 | 0.023689 | -0.003207 | 0.012811 | 0.013674 | 0.025581 | -0.023557 | 0.023766 | 24.047 | No |
| rs2213429 | 22 | 37217172 | T/C | -0.066074 | 0.013946 | 0.058923 | 0.027964 | 0.060653 | 0.025761 | -0.007179 | 0.013832 | -0.019918 | 0.028072 | 0.031738 | 0.025919 | 22.447 | No |

**Table S549:** Morningness → Drinks per week (8 SNPs, 0 at the stricter selection threshold)

| | | | | Exposure | | | | | | Outcome | | | | | | | |
|---|---|---|---|---|---|---|---|---|---|---|---|---|---|---|---|---|---|
| SNP | Chr | Position (bp) | EA/OA | $\hat{\gamma}_o$ | SE | $\hat{\gamma}_f$ | SE | $\hat{\gamma}_m$ | SE | $\hat{\beta}_o$ | SE | $\hat{\beta}_f$ | SE | $\hat{\beta}_m$ | SE | $F$ | Strict |
| rs56293692 | 2 | 106069656 | G/A | 0.048401 | 0.010505 | -0.060203 | 0.020740 | -0.031660 | 0.019197 | 0.013480 | 0.018406 | -0.002815 | 0.036323 | -0.020663 | 0.033380 | 21.228 | No |
| rs10206678 | 2 | 107484852 | G/C | -0.058844 | 0.011970 | 0.066161 | 0.023865 | 0.038179 | 0.021795 | 0.016674 | 0.020929 | -0.015246 | 0.041445 | -0.012649 | 0.038305 | 24.167 | No |
| rs76586075 | 6 | 150603402 | G/A | 0.119856 | 0.025678 | -0.125922 | 0.051522 | -0.100575 | 0.047690 | 0.028590 | 0.045596 | 0.007069 | 0.091035 | -0.059262 | 0.084685 | 21.787 | No |
| rs1229690 | 7 | 26474676 | A/C | -0.049987 | 0.010737 | 0.089337 | 0.021698 | 0.007878 | 0.020221 | -0.004134 | 0.018991 | 0.041556 | 0.038283 | -0.032852 | 0.035755 | 21.674 | No |
| rs10757259 | 9 | 2198033 | A/C | -0.053577 | 0.011545 | 0.082256 | 0.023301 | 0.018764 | 0.021616 | 0.004789 | 0.020198 | -0.073101 | 0.040626 | 0.079180 | 0.037531 | 21.536 | No |
| rs10977060 | 9 | 8410813 | C/T | 0.049871 | 0.010656 | -0.053360 | 0.020933 | -0.027211 | 0.018965 | 0.024208 | 0.018812 | -0.064501 | 0.036506 | 0.014601 | 0.033328 | 21.903 | No |
| rs3758398 | 10 | 45477080 | C/T | -0.063141 | 0.012876 | 0.072923 | 0.025547 | 0.062781 | 0.023689 | 0.017499 | 0.022556 | -0.002043 | 0.045411 | -0.036838 | 0.041768 | 24.047 | No |
| rs2213429 | 22 | 37217172 | T/C | -0.066074 | 0.013946 | 0.058923 | 0.027964 | 0.060653 | 0.025761 | -0.024867 | 0.024497 | 0.028639 | 0.048227 | 0.019872 | 0.043917 | 22.447 | No |

**Table S550:** Morningness → Eczema (8 SNPs, 0 at the stricter selection threshold)

| | | | | Exposure | | | | | | Outcome | | | | | | | |
|---|---|---|---|---|---|---|---|---|---|---|---|---|---|---|---|---|---|
| SNP | Chr | Position (bp) | EA/OA | $\hat{\gamma}_o$ | SE | $\hat{\gamma}_f$ | SE | $\hat{\gamma}_m$ | SE | $\hat{\beta}_o$ | SE | $\hat{\beta}_f$ | SE | $\hat{\beta}_m$ | SE | $F$ | Strict |
| rs56293692 | 2 | 106069656 | G/A | 0.048401 | 0.010505 | -0.060203 | 0.020740 | -0.031660 | 0.019197 | -0.000556 | 0.001932 | 0.002272 | 0.003806 | -0.000638 | 0.003522 | 21.228 | No |
| rs10206678 | 2 | 107484852 | G/C | -0.058844 | 0.011970 | 0.066161 | 0.023865 | 0.038179 | 0.021795 | 0.000969 | 0.002200 | -0.000246 | 0.004365 | -0.003017 | 0.003986 | 24.167 | No |
| rs76586075 | 6 | 150603402 | G/A | 0.119856 | 0.025678 | -0.125922 | 0.051522 | -0.100575 | 0.047690 | 0.001528 | 0.004736 | 0.001785 | 0.009538 | -0.003495 | 0.008774 | 21.787 | No |
| rs1229690 | 7 | 26474676 | A/C | -0.049987 | 0.010737 | 0.089337 | 0.021698 | 0.007878 | 0.020221 | -0.001507 | 0.001973 | 0.002613 | 0.003976 | -0.000410 | 0.003698 | 21.674 | No |
| rs10757259 | 9 | 2198033 | A/C | -0.053577 | 0.011545 | 0.082256 | 0.023301 | 0.018764 | 0.021616 | -0.004092 | 0.002126 | 0.001615 | 0.004279 | 0.007591 | 0.003969 | 21.536 | No |
| rs10977060 | 9 | 8410813 | C/T | 0.049871 | 0.010656 | -0.053360 | 0.020933 | -0.027211 | 0.018965 | 0.000821 | 0.001968 | 0.003409 | 0.003865 | -0.006086 | 0.003491 | 21.903 | No |
| rs3758398 | 10 | 45477080 | C/T | -0.063141 | 0.012876 | 0.072923 | 0.025547 | 0.062781 | 0.023689 | -0.001203 | 0.002368 | -0.005082 | 0.004700 | 0.007609 | 0.004346 | 24.047 | No |
| rs2213429 | 22 | 37217172 | T/C | -0.066074 | 0.013946 | 0.058923 | 0.027964 | 0.060653 | 0.025761 | -0.003483 | 0.002578 | 0.004095 | 0.005167 | 0.002703 | 0.004744 | 22.447 | No |

**Table S551:** Morningness → Educational attainment (8 SNPs, 0 at the stricter selection threshold)

| | | | | Exposure | | | | | | Outcome | | | | | | | |
|---|---|---|---|---|---|---|---|---|---|---|---|---|---|---|---|---|---|
| SNP | Chr | Position (bp) | EA/OA | $\hat{\gamma}_o$ | SE | $\hat{\gamma}_f$ | SE | $\hat{\gamma}_m$ | SE | $\hat{\beta}_o$ | SE | $\hat{\beta}_f$ | SE | $\hat{\beta}_m$ | SE | $F$ | Strict |
| rs56293692 | 2 | 106069656 | G/A | 0.048401 | 0.010505 | -0.060203 | 0.020740 | -0.031660 | 0.019197 | 0.001210 | 0.009590 | -0.006012 | 0.018824 | 0.006402 | 0.017488 | 21.228 | No |
| rs10206678 | 2 | 107484852 | G/C | -0.058844 | 0.011970 | 0.066161 | 0.023865 | 0.038179 | 0.021795 | 0.005604 | 0.010856 | -0.016496 | 0.021596 | -0.006031 | 0.019790 | 24.167 | No |
| rs76586075 | 6 | 150603402 | G/A | 0.119856 | 0.025678 | -0.125922 | 0.051522 | -0.100575 | 0.047690 | 0.004884 | 0.023551 | -0.033328 | 0.046786 | 0.025612 | 0.043371 | 21.787 | No |
| rs1229690 | 7 | 26474676 | A/C | -0.049987 | 0.010737 | 0.089337 | 0.021698 | 0.007878 | 0.020221 | -0.003643 | 0.009795 | 0.003595 | 0.019710 | -0.000319 | 0.018405 | 21.674 | No |
| rs10757259 | 9 | 2198033 | A/C | -0.053577 | 0.011545 | 0.082256 | 0.023301 | 0.018764 | 0.021616 | 0.017431 | 0.010563 | -0.034455 | 0.021180 | -0.016346 | 0.019689 | 21.536 | No |
| rs10977060 | 9 | 8410813 | C/T | 0.049871 | 0.010656 | -0.053360 | 0.020933 | -0.027211 | 0.018965 | 0.003139 | 0.009592 | -0.005762 | 0.018856 | -0.003881 | 0.017179 | 21.903 | No |
| rs3758398 | 10 | 45477080 | C/T | -0.063141 | 0.012876 | 0.072923 | 0.025547 | 0.062781 | 0.023689 | -0.001225 | 0.011786 | 0.005243 | 0.023195 | -0.009042 | 0.021574 | 24.047 | No |
| rs2213429 | 22 | 37217172 | T/C | -0.066074 | 0.013946 | 0.058923 | 0.027964 | 0.060653 | 0.025761 | -0.020535 | 0.012641 | 0.033204 | 0.025349 | 0.004060 | 0.023458 | 22.447 | No |

**Table S552:** Morningness → Ever smoked (8 SNPs, 0 at the stricter selection threshold)

| | | | | Exposure | | | | | | Outcome | | | | | | | |
|---|---|---|---|---|---|---|---|---|---|---|---|---|---|---|---|---|---|
| SNP | Chr | Position (bp) | EA/OA | $\hat{\gamma}_o$ | SE | $\hat{\gamma}_f$ | SE | $\hat{\gamma}_m$ | SE | $\hat{\beta}_o$ | SE | $\hat{\beta}_f$ | SE | $\hat{\beta}_m$ | SE | $F$ | Strict |
| rs56293692 | 2 | 106069656 | G/A | 0.048401 | 0.010505 | -0.060203 | 0.020740 | -0.031660 | 0.019197 | -0.008774 | 0.005135 | 0.011735 | 0.010227 | 0.000718 | 0.009473 | 21.228 | No |
| rs10206678 | 2 | 107484852 | G/C | -0.058844 | 0.011970 | 0.066161 | 0.023865 | 0.038179 | 0.021795 | -0.006265 | 0.005842 | 0.001022 | 0.011759 | 0.008636 | 0.010749 | 24.167 | No |
| rs76586075 | 6 | 150603402 | G/A | 0.119856 | 0.025678 | -0.125922 | 0.051522 | -0.100575 | 0.047690 | 0.007263 | 0.012546 | -0.011888 | 0.025383 | 0.004610 | 0.023531 | 21.787 | No |
| rs1229690 | 7 | 26474676 | A/C | -0.049987 | 0.010737 | 0.089337 | 0.021698 | 0.007878 | 0.020221 | 0.000230 | 0.005246 | -0.006906 | 0.010708 | 0.003817 | 0.009985 | 21.674 | No |
| rs10757259 | 9 | 2198033 | A/C | -0.053577 | 0.011545 | 0.082256 | 0.023301 | 0.018764 | 0.021616 | -0.004892 | 0.005643 | -0.020999 | 0.011493 | 0.032294 | 0.010672 | 21.536 | No |
| rs10977060 | 9 | 8410813 | C/T | 0.049871 | 0.010656 | -0.053360 | 0.020933 | -0.027211 | 0.018965 | 0.000998 | 0.005188 | -0.004917 | 0.010298 | 0.000442 | 0.009347 | 21.903 | No |
| rs3758398 | 10 | 45477080 | C/T | -0.063141 | 0.012876 | 0.072923 | 0.025547 | 0.062781 | 0.023689 | -0.006513 | 0.006293 | 0.008811 | 0.012598 | -0.000316 | 0.011690 | 24.047 | No |
| rs2213429 | 22 | 37217172 | T/C | -0.066074 | 0.013946 | 0.058923 | 0.027964 | 0.060653 | 0.025761 | 0.010894 | 0.006802 | -0.006496 | 0.013776 | -0.012035 | 0.012709 | 22.447 | No |

**Table S553:** Morningness → Ever used cannabis (8 SNPs, 0 at the stricter selection threshold)

| | | | | Exposure | | | | | | Outcome | | | | | | | |
|---|---|---|---|---|---|---|---|---|---|---|---|---|---|---|---|---|---|
| SNP | Chr | Position (bp) | EA/OA | $\hat{\gamma}_o$ | SE | $\hat{\gamma}_f$ | SE | $\hat{\gamma}_m$ | SE | $\hat{\beta}_o$ | SE | $\hat{\beta}_f$ | SE | $\hat{\beta}_m$ | SE | $F$ | Strict |
| rs56293692 | 2 | 106069656 | G/A | 0.048401 | 0.010505 | -0.060203 | 0.020740 | -0.031660 | 0.019197 | -0.004592 | 0.007180 | -0.006178 | 0.014223 | 0.013851 | 0.013084 | 21.228 | No |
| rs10206678 | 2 | 107484852 | G/C | -0.058844 | 0.011970 | 0.066161 | 0.023865 | 0.038179 | 0.021795 | -0.007306 | 0.008163 | 0.021670 | 0.016245 | -0.011958 | 0.015022 | 24.167 | No |
| rs76586075 | 6 | 150603402 | G/A | 0.119856 | 0.025678 | -0.125922 | 0.051522 | -0.100575 | 0.047690 | -0.004829 | 0.017808 | -0.047340 | 0.035813 | 0.053668 | 0.033306 | 21.787 | No |
| rs1229690 | 7 | 26474676 | A/C | -0.049987 | 0.010737 | 0.089337 | 0.021698 | 0.007878 | 0.020221 | 0.004402 | 0.007412 | -0.019938 | 0.014993 | 0.010133 | 0.014011 | 21.674 | No |
| rs10757259 | 9 | 2198033 | A/C | -0.053577 | 0.011545 | 0.082256 | 0.023301 | 0.018764 | 0.021616 | 0.011979 | 0.007881 | -0.051339 | 0.015907 | 0.028457 | 0.014694 | 21.536 | No |
| rs10977060 | 9 | 8410813 | C/T | 0.049871 | 0.010656 | -0.053360 | 0.020933 | -0.027211 | 0.018965 | -0.003835 | 0.007337 | 0.011502 | 0.014299 | -0.005279 | 0.013054 | 21.903 | No |
| rs3758398 | 10 | 45477080 | C/T | -0.063141 | 0.012876 | 0.072923 | 0.025547 | 0.062781 | 0.023689 | 0.006246 | 0.008805 | 0.005696 | 0.017787 | -0.013704 | 0.016373 | 24.047 | No |
| rs2213429 | 22 | 37217172 | T/C | -0.066074 | 0.013946 | 0.058923 | 0.027964 | 0.060653 | 0.025761 | -0.008857 | 0.009560 | 0.032645 | 0.018875 | -0.013632 | 0.017204 | 22.447 | No |

**Table S554:** Morningness → $FEV_1$ (8 SNPs, 0 at the stricter selection threshold)

| | | | | Exposure | | | | | | Outcome | | | | | | | |
|---|---|---|---|---|---|---|---|---|---|---|---|---|---|---|---|---|---|
| SNP | Chr | Position (bp) | EA/OA | $\hat{\gamma}_o$ | SE | $\hat{\gamma}_f$ | SE | $\hat{\gamma}_m$ | SE | $\hat{\beta}_o$ | SE | $\hat{\beta}_f$ | SE | $\hat{\beta}_m$ | SE | $F$ | Strict |
| rs56293692 | 2 | 106069656 | G/A | 0.048401 | 0.010505 | -0.060203 | 0.020740 | -0.031660 | 0.019197 | 0.003105 | 0.009726 | -0.024128 | 0.019140 | 0.018517 | 0.017703 | 21.228 | No |
| rs10206678 | 2 | 107484852 | G/C | -0.058844 | 0.011970 | 0.066161 | 0.023865 | 0.038179 | 0.021795 | 0.016406 | 0.011056 | -0.064306 | 0.021979 | 0.034701 | 0.020072 | 24.167 | No |
| rs76586075 | 6 | 150603402 | G/A | 0.119856 | 0.025678 | -0.125922 | 0.051522 | -0.100575 | 0.047690 | -0.017954 | 0.023708 | -0.063137 | 0.047423 | 0.108696 | 0.044143 | 21.787 | No |
| rs1229690 | 7 | 26474676 | A/C | -0.049987 | 0.010737 | 0.089337 | 0.021698 | 0.007878 | 0.020221 | -0.017160 | 0.009915 | 0.020274 | 0.019992 | 0.010915 | 0.018668 | 21.674 | No |
| rs10757259 | 9 | 2198033 | A/C | -0.053577 | 0.011545 | 0.082256 | 0.023301 | 0.018764 | 0.021616 | 0.010786 | 0.010670 | -0.024710 | 0.021515 | -0.000993 | 0.019970 | 21.536 | No |
| rs10977060 | 9 | 8410813 | C/T | 0.049871 | 0.010656 | -0.053360 | 0.020933 | -0.027211 | 0.018965 | 0.022934 | 0.009815 | -0.018214 | 0.019306 | -0.028510 | 0.017495 | 21.903 | No |
| rs3758398 | 10 | 45477080 | C/T | -0.063141 | 0.012876 | 0.072923 | 0.025547 | 0.062781 | 0.023689 | -0.020360 | 0.011854 | 0.026554 | 0.023552 | 0.008047 | 0.021895 | 24.047 | No |
| rs2213429 | 22 | 37217172 | T/C | -0.066074 | 0.013946 | 0.058923 | 0.027964 | 0.060653 | 0.025761 | -0.025140 | 0.012885 | 0.043749 | 0.025715 | 0.003333 | 0.023714 | 22.447 | No |

**Table S555:** Morningness → Hay fever (8 SNPs, 0 at the stricter selection threshold)

| | | | | Exposure | | | | | | Outcome | | | | | | | |
|---|---|---|---|---|---|---|---|---|---|---|---|---|---|---|---|---|---|
| SNP | Chr | Position (bp) | EA/OA | $\hat{\gamma}_o$ | SE | $\hat{\gamma}_f$ | SE | $\hat{\gamma}_m$ | SE | $\hat{\beta}_o$ | SE | $\hat{\beta}_f$ | SE | $\hat{\beta}_m$ | SE | $F$ | Strict |
| rs56293692 | 2 | 106069656 | G/A | 0.048401 | 0.010505 | -0.060203 | 0.020740 | -0.031660 | 0.019197 | 0.005860 | 0.004205 | 0.004966 | 0.008358 | -0.018390 | 0.007779 | 21.228 | No |
| rs10206678 | 2 | 107484852 | G/C | -0.058844 | 0.011970 | 0.066161 | 0.023865 | 0.038179 | 0.021795 | 0.007860 | 0.004807 | -0.021846 | 0.009756 | 0.004309 | 0.008961 | 24.167 | No |
| rs76586075 | 6 | 150603402 | G/A | 0.119856 | 0.025678 | -0.125922 | 0.051522 | -0.100575 | 0.047690 | 0.000362 | 0.010223 | -0.008824 | 0.020778 | 0.004966 | 0.019314 | 21.787 | No |
| rs1229690 | 7 | 26474676 | A/C | -0.049987 | 0.010737 | 0.089337 | 0.021698 | 0.007878 | 0.020221 | 0.001782 | 0.004303 | -0.012631 | 0.008901 | 0.009672 | 0.008311 | 21.674 | No |
| rs10757259 | 9 | 2198033 | A/C | -0.053577 | 0.011545 | 0.082256 | 0.023301 | 0.018764 | 0.021616 | -0.001361 | 0.004633 | -0.002811 | 0.009546 | 0.008996 | 0.008855 | 21.536 | No |
| rs10977060 | 9 | 8410813 | C/T | 0.049871 | 0.010656 | -0.053360 | 0.020933 | -0.027211 | 0.018965 | -0.009383 | 0.004275 | 0.011970 | 0.008505 | 0.007282 | 0.007748 | 21.903 | No |
| rs3758398 | 10 | 45477080 | C/T | -0.063141 | 0.012876 | 0.072923 | 0.025547 | 0.062781 | 0.023689 | 0.010736 | 0.005157 | -0.003385 | 0.010433 | -0.016475 | 0.009678 | 24.047 | No |
| rs2213429 | 22 | 37217172 | T/C | -0.066074 | 0.013946 | 0.058923 | 0.027964 | 0.060653 | 0.025761 | 0.004730 | 0.005582 | -0.005422 | 0.011413 | -0.000088 | 0.010587 | 22.447 | No |

**Table S556:** Morningness → HDL cholesterol (8 SNPs, 0 at the stricter selection threshold)

| | | | | Exposure | | | | | | Outcome | | | | | | | |
|---|---|---|---|---|---|---|---|---|---|---|---|---|---|---|---|---|---|
| SNP | Chr | Position (bp) | EA/OA | $\hat{\gamma}_o$ | SE | $\hat{\gamma}_f$ | SE | $\hat{\gamma}_m$ | SE | $\hat{\beta}_o$ | SE | $\hat{\beta}_f$ | SE | $\hat{\beta}_m$ | SE | $F$ | Strict |
| rs56293692 | 2 | 106069656 | G/A | 0.048401 | 0.010505 | -0.060203 | 0.020740 | -0.031660 | 0.019197 | 0.014359 | 0.010969 | -0.036700 | 0.021829 | 0.004141 | 0.020246 | 21.228 | No |
| rs10206678 | 2 | 107484852 | G/C | -0.058844 | 0.011970 | 0.066161 | 0.023865 | 0.038179 | 0.021795 | 0.000717 | 0.012435 | -0.020512 | 0.024981 | 0.028686 | 0.022822 | 24.167 | No |
| rs76586075 | 6 | 150603402 | G/A | 0.119856 | 0.025678 | -0.125922 | 0.051522 | -0.100575 | 0.047690 | -0.043181 | 0.026845 | -0.013757 | 0.053643 | 0.103350 | 0.049842 | 21.787 | No |
| rs1229690 | 7 | 26474676 | A/C | -0.049987 | 0.010737 | 0.089337 | 0.021698 | 0.007878 | 0.020221 | 0.003499 | 0.011184 | 0.004095 | 0.022799 | -0.009396 | 0.021338 | 21.674 | No |
| rs10757259 | 9 | 2198033 | A/C | -0.053577 | 0.011545 | 0.082256 | 0.023301 | 0.018764 | 0.021616 | 0.007541 | 0.012061 | -0.026594 | 0.024544 | 0.004233 | 0.022788 | 21.536 | No |
| rs10977060 | 9 | 8410813 | C/T | 0.049871 | 0.010656 | -0.053360 | 0.020933 | -0.027211 | 0.018965 | -0.018667 | 0.011047 | 0.023268 | 0.021906 | 0.020691 | 0.019951 | 21.903 | No |
| rs3758398 | 10 | 45477080 | C/T | -0.063141 | 0.012876 | 0.072923 | 0.025547 | 0.062781 | 0.023689 | -0.017464 | 0.013459 | 0.029470 | 0.026932 | 0.002937 | 0.025028 | 24.047 | No |
| rs2213429 | 22 | 37217172 | T/C | -0.066074 | 0.013946 | 0.058923 | 0.027964 | 0.060653 | 0.025761 | -0.006082 | 0.014541 | 0.023290 | 0.029527 | -0.013045 | 0.027146 | 22.447 | No |

**Table S557:** Morningness → Height (8 SNPs, 0 at the stricter selection threshold)

| | | | | Exposure | | | | | | Outcome | | | | | | | |
|---|---|---|---|---|---|---|---|---|---|---|---|---|---|---|---|---|---|
| SNP | Chr | Position (bp) | EA/OA | $\hat{\gamma}_o$ | SE | $\hat{\gamma}_f$ | SE | $\hat{\gamma}_m$ | SE | $\hat{\beta}_o$ | SE | $\hat{\beta}_f$ | SE | $\hat{\beta}_m$ | SE | $F$ | Strict |
| rs56293692 | 2 | 106069656 | G/A | 0.048401 | 0.010505 | -0.060203 | 0.020740 | -0.031660 | 0.019197 | -0.022445 | 0.008681 | 0.016233 | 0.016859 | 0.024709 | 0.015702 | 21.228 | No |
| rs10206678 | 2 | 107484852 | G/C | -0.058844 | 0.011970 | 0.066161 | 0.023865 | 0.038179 | 0.021795 | -0.022189 | 0.009793 | 0.013314 | 0.019265 | 0.034090 | 0.017662 | 24.167 | No |
| rs76586075 | 6 | 150603402 | G/A | 0.119856 | 0.025678 | -0.125922 | 0.051522 | -0.100575 | 0.047690 | -0.010733 | 0.021283 | -0.023345 | 0.041910 | 0.026584 | 0.038860 | 21.787 | No |
| rs1229690 | 7 | 26474676 | A/C | -0.049987 | 0.010737 | 0.089337 | 0.021698 | 0.007878 | 0.020221 | -0.000539 | 0.008863 | 0.002500 | 0.017633 | 0.006043 | 0.016515 | 21.674 | No |
| rs10757259 | 9 | 2198033 | A/C | -0.053577 | 0.011545 | 0.082256 | 0.023301 | 0.018764 | 0.021616 | -0.005871 | 0.009548 | 0.008525 | 0.018932 | -0.004257 | 0.017639 | 21.536 | No |
| rs10977060 | 9 | 8410813 | C/T | 0.049871 | 0.010656 | -0.053360 | 0.020933 | -0.027211 | 0.018965 | -0.018934 | 0.008615 | -0.001069 | 0.016802 | 0.022755 | 0.015375 | 21.903 | No |
| rs3758398 | 10 | 45477080 | C/T | -0.063141 | 0.012876 | 0.072923 | 0.025547 | 0.062781 | 0.023689 | 0.003442 | 0.010659 | -0.047968 | 0.020809 | 0.030953 | 0.019389 | 24.047 | No |
| rs2213429 | 22 | 37217172 | T/C | -0.066074 | 0.013946 | 0.058923 | 0.027964 | 0.060653 | 0.025761 | -0.001198 | 0.011386 | -0.014166 | 0.022610 | 0.015298 | 0.020975 | 22.447 | No |

**Table S558:** Morningness → Hourly income (8 SNPs, 0 at the stricter selection threshold)

| | | | | Exposure | | | | | | Outcome | | | | | | | |
|---|---|---|---|---|---|---|---|---|---|---|---|---|---|---|---|---|---|
| SNP | Chr | Position (bp) | EA/OA | $\hat{\gamma}_o$ | SE | $\hat{\gamma}_f$ | SE | $\hat{\gamma}_m$ | SE | $\hat{\beta}_o$ | SE | $\hat{\beta}_f$ | SE | $\hat{\beta}_m$ | SE | $F$ | Strict |
| rs56293692 | 2 | 106069656 | G/A | 0.048401 | 0.010505 | -0.060203 | 0.020740 | -0.031660 | 0.019197 | -0.005735 | 0.012562 | 0.014153 | 0.022867 | -0.008399 | 0.020868 | 21.228 | No |
| rs10206678 | 2 | 107484852 | G/C | -0.058844 | 0.011970 | 0.066161 | 0.023865 | 0.038179 | 0.021795 | -0.000523 | 0.014306 | 0.001670 | 0.026217 | -0.002895 | 0.023574 | 24.167 | No |
| rs76586075 | 6 | 150603402 | G/A | 0.119856 | 0.025678 | -0.125922 | 0.051522 | -0.100575 | 0.047690 | 0.003413 | 0.031029 | -0.021610 | 0.057099 | 0.031034 | 0.052499 | 21.787 | No |
| rs1229690 | 7 | 26474676 | A/C | -0.049987 | 0.010737 | 0.089337 | 0.021698 | 0.007878 | 0.020221 | -0.001960 | 0.012809 | -0.005071 | 0.023919 | 0.003752 | 0.021957 | 21.674 | No |
| rs10757259 | 9 | 2198033 | A/C | -0.053577 | 0.011545 | 0.082256 | 0.023301 | 0.018764 | 0.021616 | 0.006048 | 0.013845 | 0.014343 | 0.025684 | -0.028469 | 0.023561 | 21.536 | No |
| rs10977060 | 9 | 8410813 | C/T | 0.049871 | 0.010656 | -0.053360 | 0.020933 | -0.027211 | 0.018965 | -0.018541 | 0.012755 | 0.008147 | 0.023148 | 0.022890 | 0.020584 | 21.903 | No |
| rs3758398 | 10 | 45477080 | C/T | -0.063141 | 0.012876 | 0.072923 | 0.025547 | 0.062781 | 0.023689 | 0.010749 | 0.015445 | -0.017831 | 0.028148 | -0.011148 | 0.025752 | 24.047 | No |
| rs2213429 | 22 | 37217172 | T/C | -0.066074 | 0.013946 | 0.058923 | 0.027964 | 0.060653 | 0.025761 | 0.013020 | 0.016636 | 0.006527 | 0.030811 | -0.032527 | 0.027988 | 22.447 | No |

**Table S559:** Morningness → Household income (8 SNPs, 0 at the stricter selection threshold)

| | | | | Exposure | | | | | | Outcome | | | | | | | |
|---|---|---|---|---|---|---|---|---|---|---|---|---|---|---|---|---|---|
| SNP | Chr | Position (bp) | EA/OA | $\hat{\gamma}_o$ | SE | $\hat{\gamma}_f$ | SE | $\hat{\gamma}_m$ | SE | $\hat{\beta}_o$ | SE | $\hat{\beta}_f$ | SE | $\hat{\beta}_m$ | SE | $F$ | Strict |
| rs56293692 | 2 | 106069656 | G/A | 0.048401 | 0.010505 | -0.060203 | 0.020740 | -0.031660 | 0.019197 | 0.004358 | 0.010222 | -0.023107 | 0.019870 | 0.011340 | 0.018337 | 21.228 | No |
| rs10206678 | 2 | 107484852 | G/C | -0.058844 | 0.011970 | 0.066161 | 0.023865 | 0.038179 | 0.021795 | -0.005519 | 0.011657 | 0.031543 | 0.022904 | -0.023345 | 0.020954 | 24.167 | No |
| rs76586075 | 6 | 150603402 | G/A | 0.119856 | 0.025678 | -0.125922 | 0.051522 | -0.100575 | 0.047690 | -0.004292 | 0.025187 | 0.025317 | 0.049236 | -0.022084 | 0.045269 | 21.787 | No |
| rs1229690 | 7 | 26474676 | A/C | -0.049987 | 0.010737 | 0.089337 | 0.021698 | 0.007878 | 0.020221 | 0.021750 | 0.010470 | -0.033873 | 0.020809 | -0.004071 | 0.019350 | 21.674 | No |
| rs10757259 | 9 | 2198033 | A/C | -0.053577 | 0.011545 | 0.082256 | 0.023301 | 0.018764 | 0.021616 | 0.028603 | 0.011233 | -0.033907 | 0.022343 | -0.023742 | 0.020735 | 21.536 | No |
| rs10977060 | 9 | 8410813 | C/T | 0.049871 | 0.010656 | -0.053360 | 0.020933 | -0.027211 | 0.018965 | 0.014253 | 0.010360 | -0.012384 | 0.020122 | -0.015792 | 0.018211 | 21.903 | No |
| rs3758398 | 10 | 45477080 | C/T | -0.063141 | 0.012876 | 0.072923 | 0.025547 | 0.062781 | 0.023689 | 0.018957 | 0.012576 | -0.024742 | 0.024491 | -0.016685 | 0.022610 | 24.047 | No |
| rs2213429 | 22 | 37217172 | T/C | -0.066074 | 0.013946 | 0.058923 | 0.027964 | 0.060653 | 0.025761 | -0.017451 | 0.013591 | 0.048118 | 0.026797 | -0.005268 | 0.024626 | 22.447 | No |

**Table S560:** Morningness → Migraine (8 SNPs, 0 at the stricter selection threshold)

| | | | | Exposure | | | | | | Outcome | | | | | | | |
|---|---|---|---|---|---|---|---|---|---|---|---|---|---|---|---|---|---|
| SNP | Chr | Position (bp) | EA/OA | $\hat{\gamma}_o$ | SE | $\hat{\gamma}_f$ | SE | $\hat{\gamma}_m$ | SE | $\hat{\beta}_o$ | SE | $\hat{\beta}_f$ | SE | $\hat{\beta}_m$ | SE | $F$ | Strict |
| rs56293692 | 2 | 106069656 | G/A | 0.048401 | 0.010505 | -0.060203 | 0.020740 | -0.031660 | 0.019197 | 0.000508 | 0.003339 | 0.001516 | 0.006577 | -0.003702 | 0.006078 | 21.228 | No |
| rs10206678 | 2 | 107484852 | G/C | -0.058844 | 0.011970 | 0.066161 | 0.023865 | 0.038179 | 0.021795 | 0.003734 | 0.003813 | -0.014737 | 0.007601 | 0.009688 | 0.006927 | 24.167 | No |
| rs76586075 | 6 | 150603402 | G/A | 0.119856 | 0.025678 | -0.125922 | 0.051522 | -0.100575 | 0.047690 | 0.001173 | 0.008166 | 0.026110 | 0.016338 | -0.019546 | 0.015079 | 21.787 | No |
| rs1229690 | 7 | 26474676 | A/C | -0.049987 | 0.010737 | 0.089337 | 0.021698 | 0.007878 | 0.020221 | 0.004091 | 0.003416 | -0.016352 | 0.006858 | 0.006422 | 0.006404 | 21.674 | No |
| rs10757259 | 9 | 2198033 | A/C | -0.053577 | 0.011545 | 0.082256 | 0.023301 | 0.018764 | 0.021616 | -0.001399 | 0.003668 | -0.002719 | 0.007407 | 0.001969 | 0.006882 | 21.536 | No |
| rs10977060 | 9 | 8410813 | C/T | 0.049871 | 0.010656 | -0.053360 | 0.020933 | -0.027211 | 0.018965 | 0.000050 | 0.003396 | 0.006731 | 0.006636 | -0.006390 | 0.006011 | 21.903 | No |
| rs3758398 | 10 | 45477080 | C/T | -0.063141 | 0.012876 | 0.072923 | 0.025547 | 0.062781 | 0.023689 | -0.002545 | 0.004095 | 0.010739 | 0.008104 | -0.003349 | 0.007521 | 24.047 | No |
| rs2213429 | 22 | 37217172 | T/C | -0.066074 | 0.013946 | 0.058923 | 0.027964 | 0.060653 | 0.025761 | 0.008965 | 0.004451 | -0.018680 | 0.008909 | 0.000255 | 0.008198 | 22.447 | No |

**Table S561:** Morningness → Myopia (8 SNPs, 0 at the stricter selection threshold)

| | | | | Exposure | | | | | | Outcome | | | | | | | |
|---|---|---|---|---|---|---|---|---|---|---|---|---|---|---|---|---|---|
| SNP | Chr | Position (bp) | EA/OA | $\hat{\gamma}_o$ | SE | $\hat{\gamma}_f$ | SE | $\hat{\gamma}_m$ | SE | $\hat{\beta}_o$ | SE | $\hat{\beta}_f$ | SE | $\hat{\beta}_m$ | SE | $F$ | Strict |
| rs56293692 | 2 | 106069656 | G/A | 0.048401 | 0.010505 | -0.060203 | 0.020740 | -0.031660 | 0.019197 | -0.003131 | 0.007807 | -0.012861 | 0.013596 | 0.017055 | 0.012430 | 21.228 | No |
| rs10206678 | 2 | 107484852 | G/C | -0.058844 | 0.011970 | 0.066161 | 0.023865 | 0.038179 | 0.021795 | -0.010925 | 0.008879 | 0.009554 | 0.015527 | 0.010059 | 0.013896 | 24.167 | No |
| rs76586075 | 6 | 150603402 | G/A | 0.119856 | 0.025678 | -0.125922 | 0.051522 | -0.100575 | 0.047690 | 0.009125 | 0.019012 | 0.033205 | 0.033175 | -0.057557 | 0.030093 | 21.787 | No |
| rs1229690 | 7 | 26474676 | A/C | -0.049987 | 0.010737 | 0.089337 | 0.021698 | 0.007878 | 0.020221 | 0.000713 | 0.008005 | 0.014096 | 0.014081 | -0.012082 | 0.013012 | 21.674 | No |
| rs10757259 | 9 | 2198033 | A/C | -0.053577 | 0.011545 | 0.082256 | 0.023301 | 0.018764 | 0.021616 | -0.006731 | 0.008546 | -0.005759 | 0.015377 | 0.013328 | 0.014100 | 21.536 | No |
| rs10977060 | 9 | 8410813 | C/T | 0.049871 | 0.010656 | -0.053360 | 0.020933 | -0.027211 | 0.018965 | -0.004838 | 0.007942 | 0.004843 | 0.013787 | 0.003111 | 0.012259 | 21.903 | No |
| rs3758398 | 10 | 45477080 | C/T | -0.063141 | 0.012876 | 0.072923 | 0.025547 | 0.062781 | 0.023689 | -0.006908 | 0.009477 | -0.002141 | 0.016526 | 0.009124 | 0.015240 | 24.047 | No |
| rs2213429 | 22 | 37217172 | T/C | -0.066074 | 0.013946 | 0.058923 | 0.027964 | 0.060653 | 0.025761 | 0.003213 | 0.010247 | -0.001209 | 0.018374 | 0.000294 | 0.016408 | 22.447 | No |

**Table S562:** Morningness → Neuroticism (8 SNPs, 0 at the stricter selection threshold)

| | | | | Exposure | | | | | | Outcome | | | | | | | |
|---|---|---|---|---|---|---|---|---|---|---|---|---|---|---|---|---|---|
| SNP | Chr | Position (bp) | EA/OA | $\hat{\gamma}_o$ | SE | $\hat{\gamma}_f$ | SE | $\hat{\gamma}_m$ | SE | $\hat{\beta}_o$ | SE | $\hat{\beta}_f$ | SE | $\hat{\beta}_m$ | SE | $F$ | Strict |
| rs56293692 | 2 | 106069656 | G/A | 0.048401 | 0.010505 | -0.060203 | 0.020740 | -0.031660 | 0.019197 | -0.005514 | 0.011576 | 0.000399 | 0.022510 | 0.010411 | 0.020741 | 21.228 | No |
| rs10206678 | 2 | 107484852 | G/C | -0.058844 | 0.011970 | 0.066161 | 0.023865 | 0.038179 | 0.021795 | -0.019450 | 0.013171 | -0.004430 | 0.025949 | 0.037117 | 0.023705 | 24.167 | No |
| rs76586075 | 6 | 150603402 | G/A | 0.119856 | 0.025678 | -0.125922 | 0.051522 | -0.100575 | 0.047690 | -0.023768 | 0.028419 | 0.002167 | 0.056512 | 0.038460 | 0.052309 | 21.787 | No |
| rs1229690 | 7 | 26474676 | A/C | -0.049987 | 0.010737 | 0.089337 | 0.021698 | 0.007878 | 0.020221 | 0.000220 | 0.011825 | -0.019122 | 0.023650 | 0.011907 | 0.021986 | 21.674 | No |
| rs10757259 | 9 | 2198033 | A/C | -0.053577 | 0.011545 | 0.082256 | 0.023301 | 0.018764 | 0.021616 | 0.010700 | 0.012706 | -0.042308 | 0.025382 | 0.018318 | 0.023528 | 21.536 | No |
| rs10977060 | 9 | 8410813 | C/T | 0.049871 | 0.010656 | -0.053360 | 0.020933 | -0.027211 | 0.018965 | 0.002723 | 0.011758 | -0.023806 | 0.022845 | 0.028760 | 0.020645 | 21.903 | No |
| rs3758398 | 10 | 45477080 | C/T | -0.063141 | 0.012876 | 0.072923 | 0.025547 | 0.062781 | 0.023689 | -0.012457 | 0.014205 | 0.026821 | 0.027838 | -0.000331 | 0.025706 | 24.047 | No |
| rs2213429 | 22 | 37217172 | T/C | -0.066074 | 0.013946 | 0.058923 | 0.027964 | 0.060653 | 0.025761 | 0.018329 | 0.015454 | -0.026998 | 0.030345 | -0.016595 | 0.027834 | 22.447 | No |

**Table S563:** Morningness → Non-HDL cholesterol (8 SNPs, 0 at the stricter selection threshold)

| | | | | Exposure | | | | | | Outcome | | | | | | | |
|---|---|---|---|---|---|---|---|---|---|---|---|---|---|---|---|---|---|
| SNP | Chr | Position (bp) | EA/OA | $\hat{\gamma}_o$ | SE | $\hat{\gamma}_f$ | SE | $\hat{\gamma}_m$ | SE | $\hat{\beta}_o$ | SE | $\hat{\beta}_f$ | SE | $\hat{\beta}_m$ | SE | $F$ | Strict |
| rs56293692 | 2 | 106069656 | G/A | 0.048401 | 0.010505 | -0.060203 | 0.020740 | -0.031660 | 0.019197 | -0.009660 | 0.010611 | 0.014089 | 0.021112 | -0.002767 | 0.019569 | 21.228 | No |
| rs10206678 | 2 | 107484852 | G/C | -0.058844 | 0.011970 | 0.066161 | 0.023865 | 0.038179 | 0.021795 | -0.006367 | 0.012060 | 0.013178 | 0.024248 | 0.002845 | 0.022177 | 24.167 | No |
| rs76586075 | 6 | 150603402 | G/A | 0.119856 | 0.025678 | -0.125922 | 0.051522 | -0.100575 | 0.047690 | -0.000545 | 0.026189 | 0.015678 | 0.052132 | -0.019651 | 0.048538 | 21.787 | No |
| rs1229690 | 7 | 26474676 | A/C | -0.049987 | 0.010737 | 0.089337 | 0.021698 | 0.007878 | 0.020221 | 0.008371 | 0.010842 | -0.004643 | 0.022061 | -0.013951 | 0.020602 | 21.674 | No |
| rs10757259 | 9 | 2198033 | A/C | -0.053577 | 0.011545 | 0.082256 | 0.023301 | 0.018764 | 0.021616 | 0.008298 | 0.011702 | -0.048583 | 0.023740 | 0.015676 | 0.022003 | 21.536 | No |
| rs10977060 | 9 | 8410813 | C/T | 0.049871 | 0.010656 | -0.053360 | 0.020933 | -0.027211 | 0.018965 | -0.007974 | 0.010717 | 0.015108 | 0.021202 | -0.002956 | 0.019270 | 21.903 | No |
| rs3758398 | 10 | 45477080 | C/T | -0.063141 | 0.012876 | 0.072923 | 0.025547 | 0.062781 | 0.023689 | -0.000354 | 0.013042 | -0.001488 | 0.025950 | 0.000573 | 0.024124 | 24.047 | No |
| rs2213429 | 22 | 37217172 | T/C | -0.066074 | 0.013946 | 0.058923 | 0.027964 | 0.060653 | 0.025761 | 0.001308 | 0.014080 | -0.018992 | 0.028505 | 0.026436 | 0.026302 | 22.447 | No |

**Table S564:** Morningness → Number of children (8 SNPs, 0 at the stricter selection threshold)

| | | | | Exposure | | | | | | Outcome | | | | | | | |
|---|---|---|---|---|---|---|---|---|---|---|---|---|---|---|---|---|---|
| SNP | Chr | Position (bp) | EA/OA | $\hat{\gamma}_o$ | SE | $\hat{\gamma}_f$ | SE | $\hat{\gamma}_m$ | SE | $\hat{\beta}_o$ | SE | $\hat{\beta}_f$ | SE | $\hat{\beta}_m$ | SE | $F$ | Strict |
| rs56293692 | 2 | 106069656 | G/A | 0.048401 | 0.010505 | -0.060203 | 0.020740 | -0.031660 | 0.019197 | 0.008885 | 0.010403 | 0.012109 | 0.020564 | -0.035717 | 0.019034 | 21.228 | No |
| rs10206678 | 2 | 107484852 | G/C | -0.058844 | 0.011970 | 0.066161 | 0.023865 | 0.038179 | 0.021795 | 0.000650 | 0.011848 | -0.011826 | 0.023647 | 0.009895 | 0.021606 | 24.167 | No |
| rs76586075 | 6 | 150603402 | G/A | 0.119856 | 0.025678 | -0.125922 | 0.051522 | -0.100575 | 0.047690 | -0.016312 | 0.025393 | 0.043619 | 0.051103 | -0.014031 | 0.047343 | 21.787 | No |
| rs1229690 | 7 | 26474676 | A/C | -0.049987 | 0.010737 | 0.089337 | 0.021698 | 0.007878 | 0.020221 | 0.003052 | 0.010628 | -0.022242 | 0.021506 | 0.020482 | 0.020044 | 21.674 | No |
| rs10757259 | 9 | 2198033 | A/C | -0.053577 | 0.011545 | 0.082256 | 0.023301 | 0.018764 | 0.021616 | 0.019362 | 0.011429 | -0.028674 | 0.023092 | 0.001375 | 0.021424 | 21.536 | No |
| rs10977060 | 9 | 8410813 | C/T | 0.049871 | 0.010656 | -0.053360 | 0.020933 | -0.027211 | 0.018965 | 0.015867 | 0.010548 | -0.003188 | 0.020743 | -0.026746 | 0.018798 | 21.903 | No |
| rs3758398 | 10 | 45477080 | C/T | -0.063141 | 0.012876 | 0.072923 | 0.025547 | 0.062781 | 0.023689 | 0.011615 | 0.012744 | -0.043329 | 0.025318 | 0.007183 | 0.023479 | 24.047 | No |
| rs2213429 | 22 | 37217172 | T/C | -0.066074 | 0.013946 | 0.058923 | 0.027964 | 0.060653 | 0.025761 | -0.005936 | 0.013804 | 0.017865 | 0.027701 | -0.006756 | 0.025526 | 22.447 | No |

**Table S565:** Morningness → Self-rated health (8 SNPs, 0 at the stricter selection threshold)

| | | | | Exposure | | | | | | Outcome | | | | | | | |
|---|---|---|---|---|---|---|---|---|---|---|---|---|---|---|---|---|---|
| SNP | Chr | Position (bp) | EA/OA | $\hat{\gamma}_o$ | SE | $\hat{\gamma}_f$ | SE | $\hat{\gamma}_m$ | SE | $\hat{\beta}_o$ | SE | $\hat{\beta}_f$ | SE | $\hat{\beta}_m$ | SE | $F$ | Strict |
| rs56293692 | 2 | 106069656 | G/A | 0.048401 | 0.010505 | -0.060203 | 0.020740 | -0.031660 | 0.019197 | 0.000616 | 0.010455 | -0.032424 | 0.020625 | 0.025977 | 0.019098 | 21.228 | No |
| rs10206678 | 2 | 107484852 | G/C | -0.058844 | 0.011970 | 0.066161 | 0.023865 | 0.038179 | 0.021795 | -0.003009 | 0.011904 | -0.013483 | 0.023731 | 0.023912 | 0.021680 | 24.167 | No |
| rs76586075 | 6 | 150603402 | G/A | 0.119856 | 0.025678 | -0.125922 | 0.051522 | -0.100575 | 0.047690 | -0.011917 | 0.025546 | 0.027648 | 0.051203 | -0.002037 | 0.047422 | 21.787 | No |
| rs1229690 | 7 | 26474676 | A/C | -0.049987 | 0.010737 | 0.089337 | 0.021698 | 0.007878 | 0.020221 | -0.009161 | 0.010679 | 0.039518 | 0.021581 | -0.015856 | 0.020116 | 21.674 | No |
| rs10757259 | 9 | 2198033 | A/C | -0.053577 | 0.011545 | 0.082256 | 0.023301 | 0.018764 | 0.021616 | 0.000804 | 0.011489 | 0.034751 | 0.023175 | -0.034463 | 0.021510 | 21.536 | No |
| rs10977060 | 9 | 8410813 | C/T | 0.049871 | 0.010656 | -0.053360 | 0.020933 | -0.027211 | 0.018965 | -0.005125 | 0.010584 | -0.003474 | 0.020797 | 0.010226 | 0.018853 | 21.903 | No |
| rs3758398 | 10 | 45477080 | C/T | -0.063141 | 0.012876 | 0.072923 | 0.025547 | 0.062781 | 0.023689 | -0.010974 | 0.012805 | 0.011122 | 0.025397 | 0.011919 | 0.023572 | 24.047 | No |
| rs2213429 | 22 | 37217172 | T/C | -0.066074 | 0.013946 | 0.058923 | 0.027964 | 0.060653 | 0.025761 | -0.005387 | 0.013875 | 0.018451 | 0.027799 | -0.007223 | 0.025628 | 22.447 | No |

**Table S566:** Morningness → Subjective well-being (8 SNPs, 0 at the stricter selection threshold)

| | | | | Exposure | | | | | | Outcome | | | | | | | |
|---|---|---|---|---|---|---|---|---|---|---|---|---|---|---|---|---|---|
| SNP | Chr | Position (bp) | EA/OA | $\hat{\gamma}_o$ | SE | $\hat{\gamma}_f$ | SE | $\hat{\gamma}_m$ | SE | $\hat{\beta}_o$ | SE | $\hat{\beta}_f$ | SE | $\hat{\beta}_m$ | SE | $F$ | Strict |
| rs56293692 | 2 | 106069656 | G/A | 0.048401 | 0.010505 | -0.060203 | 0.020740 | -0.031660 | 0.019197 | 0.004486 | 0.016781 | 0.002693 | 0.032823 | -0.003675 | 0.030768 | 21.228 | No |
| rs10206678 | 2 | 107484852 | G/C | -0.058844 | 0.011970 | 0.066161 | 0.023865 | 0.038179 | 0.021795 | -0.001503 | 0.019148 | 0.018124 | 0.037403 | -0.012847 | 0.034516 | 24.167 | No |
| rs76586075 | 6 | 150603402 | G/A | 0.119856 | 0.025678 | -0.125922 | 0.051522 | -0.100575 | 0.047690 | 0.082148 | 0.041072 | -0.065418 | 0.079806 | -0.075892 | 0.074449 | 21.787 | No |
| rs1229690 | 7 | 26474676 | A/C | -0.049987 | 0.010737 | 0.089337 | 0.021698 | 0.007878 | 0.020221 | -0.021350 | 0.017204 | 0.059789 | 0.034387 | -0.015894 | 0.032055 | 21.674 | No |
| rs10757259 | 9 | 2198033 | A/C | -0.053577 | 0.011545 | 0.082256 | 0.023301 | 0.018764 | 0.021616 | -0.006252 | 0.018487 | 0.029238 | 0.036892 | -0.008897 | 0.034419 | 21.536 | No |
| rs10977060 | 9 | 8410813 | C/T | 0.049871 | 0.010656 | -0.053360 | 0.020933 | -0.027211 | 0.018965 | 0.001360 | 0.017209 | -0.024294 | 0.032936 | 0.016366 | 0.030227 | 21.903 | No |
| rs3758398 | 10 | 45477080 | C/T | -0.063141 | 0.012876 | 0.072923 | 0.025547 | 0.062781 | 0.023689 | 0.026440 | 0.020657 | 0.022058 | 0.039962 | -0.078365 | 0.037353 | 24.047 | No |
| rs2213429 | 22 | 37217172 | T/C | -0.066074 | 0.013946 | 0.058923 | 0.027964 | 0.060653 | 0.025761 | 0.016111 | 0.022049 | -0.022637 | 0.044544 | 0.013512 | 0.041126 | 22.447 | No |

**Table S567:** Morningness → Systolic blood pressure (8 SNPs, 0 at the stricter selection threshold)

| | | | | Exposure | | | | | | Outcome | | | | | | | |
|---|---|---|---|---|---|---|---|---|---|---|---|---|---|---|---|---|---|
| SNP | Chr | Position (bp) | EA/OA | $\hat{\gamma}_o$ | SE | $\hat{\gamma}_f$ | SE | $\hat{\gamma}_m$ | SE | $\hat{\beta}_o$ | SE | $\hat{\beta}_f$ | SE | $\hat{\beta}_m$ | SE | $F$ | Strict |
| rs56293692 | 2 | 106069656 | G/A | 0.048401 | 0.010505 | -0.060203 | 0.020740 | -0.031660 | 0.019197 | -0.000392 | 0.010438 | -0.008970 | 0.020713 | 0.011145 | 0.019189 | 21.228 | No |
| rs10206678 | 2 | 107484852 | G/C | -0.058844 | 0.011970 | 0.066161 | 0.023865 | 0.038179 | 0.021795 | -0.001805 | 0.011870 | 0.011472 | 0.023879 | -0.005266 | 0.021863 | 24.167 | No |
| rs76586075 | 6 | 150603402 | G/A | 0.119856 | 0.025678 | -0.125922 | 0.051522 | -0.100575 | 0.047690 | 0.035505 | 0.025555 | 0.043276 | 0.051462 | -0.103253 | 0.047681 | 21.787 | No |
| rs1229690 | 7 | 26474676 | A/C | -0.049987 | 0.010737 | 0.089337 | 0.021698 | 0.007878 | 0.020221 | 0.012220 | 0.010665 | -0.011147 | 0.021703 | -0.008949 | 0.020243 | 21.674 | No |
| rs10757259 | 9 | 2198033 | A/C | -0.053577 | 0.011545 | 0.082256 | 0.023301 | 0.018764 | 0.021616 | -0.021339 | 0.011489 | -0.001362 | 0.023326 | 0.018634 | 0.021644 | 21.536 | No |
| rs10977060 | 9 | 8410813 | C/T | 0.049871 | 0.010656 | -0.053360 | 0.020933 | -0.027211 | 0.018965 | -0.029235 | 0.010550 | 0.032199 | 0.020872 | 0.015625 | 0.018960 | 21.903 | No |
| rs3758398 | 10 | 45477080 | C/T | -0.063141 | 0.012876 | 0.072923 | 0.025547 | 0.062781 | 0.023689 | -0.006335 | 0.012813 | 0.019014 | 0.025521 | -0.022258 | 0.023702 | 24.047 | No |
| rs2213429 | 22 | 37217172 | T/C | -0.066074 | 0.013946 | 0.058923 | 0.027964 | 0.060653 | 0.025761 | -0.006369 | 0.013840 | -0.000798 | 0.028011 | 0.009027 | 0.025854 | 22.447 | No |

### Myopia

**Table S568:** Myopia → Age at first birth (2 SNPs, 0 at the stricter selection threshold)

| | | | | Exposure | | | | | | Outcome | | | | | | | |
|---|---|---|---|---|---|---|---|---|---|---|---|---|---|---|---|---|---|
| SNP | Chr | Position (bp) | EA/OA | $\hat{\gamma}_o$ | SE | $\hat{\gamma}_f$ | SE | $\hat{\gamma}_m$ | SE | $\hat{\beta}_o$ | SE | $\hat{\beta}_f$ | SE | $\hat{\beta}_m$ | SE | $F$ | Strict |
| rs62495023 | 8 | 22740378 | C/T | -0.050331 | 0.010480 | 0.037031 | 0.018325 | 0.055758 | 0.016917 | 0.019321 | 0.021566 | -0.042351 | 0.044078 | 0.022125 | 0.040793 | 23.065 | No |
| rs4550514 | 17 | 61583856 | C/T | 0.038638 | 0.007968 | -0.019610 | 0.013997 | -0.057920 | 0.012376 | -0.010070 | 0.016511 | 0.013580 | 0.033596 | -0.000010 | 0.030142 | 23.514 | No |

**Table S569:** Myopia → Age at menarche (2 SNPs, 0 at the stricter selection threshold)

| | | | | Exposure | | | | | | Outcome | | | | | | | |
|---|---|---|---|---|---|---|---|---|---|---|---|---|---|---|---|---|---|
| SNP | Chr | Position (bp) | EA/OA | $\hat{\gamma}_o$ | SE | $\hat{\gamma}_f$ | SE | $\hat{\gamma}_m$ | SE | $\hat{\beta}_o$ | SE | $\hat{\beta}_f$ | SE | $\hat{\beta}_m$ | SE | $F$ | Strict |
| rs62495023 | 8 | 22740378 | C/T | -0.050331 | 0.010480 | 0.037031 | 0.018325 | 0.055758 | 0.016917 | 0.031252 | 0.018435 | -0.044568 | 0.036355 | -0.010658 | 0.033558 | 23.065 | No |
| rs4550514 | 17 | 61583856 | C/T | 0.038638 | 0.007968 | -0.019610 | 0.013997 | -0.057920 | 0.012376 | 0.004434 | 0.014144 | -0.016014 | 0.027696 | 0.021822 | 0.024810 | 23.514 | No |

**Table S570:** Myopia → Asthma (2 SNPs, 0 at the stricter selection threshold)

| | | | | Exposure | | | | | | Outcome | | | | | | | |
|---|---|---|---|---|---|---|---|---|---|---|---|---|---|---|---|---|---|
| SNP | Chr | Position (bp) | EA/OA | $\hat{\gamma}_o$ | SE | $\hat{\gamma}_f$ | SE | $\hat{\gamma}_m$ | SE | $\hat{\beta}_o$ | SE | $\hat{\beta}_f$ | SE | $\hat{\beta}_m$ | SE | $F$ | Strict |
| rs62495023 | 8 | 22740378 | C/T | -0.050331 | 0.010480 | 0.037031 | 0.018325 | 0.055758 | 0.016917 | -0.000721 | 0.005245 | -0.002888 | 0.010452 | 0.005408 | 0.009762 | 23.065 | No |
| rs4550514 | 17 | 61583856 | C/T | 0.038638 | 0.007968 | -0.019610 | 0.013997 | -0.057920 | 0.012376 | -0.001495 | 0.003987 | 0.008010 | 0.007907 | -0.005731 | 0.007139 | 23.514 | No |

**Table S571:** Myopia → BMI (2 SNPs, 0 at the stricter selection threshold)

| | | | | Exposure | | | | | | Outcome | | | | | | | |
|---|---|---|---|---|---|---|---|---|---|---|---|---|---|---|---|---|---|
| SNP | Chr | Position (bp) | EA/OA | $\hat{\gamma}_o$ | SE | $\hat{\gamma}_f$ | SE | $\hat{\gamma}_m$ | SE | $\hat{\beta}_o$ | SE | $\hat{\beta}_f$ | SE | $\hat{\beta}_m$ | SE | $F$ | Strict |
| rs62495023 | 8 | 22740378 | C/T | -0.050331 | 0.010480 | 0.037031 | 0.018325 | 0.055758 | 0.016917 | -0.001222 | 0.013622 | -0.010120 | 0.027341 | 0.012914 | 0.025549 | 23.065 | No |
| rs4550514 | 17 | 61583856 | C/T | 0.038638 | 0.007968 | -0.019610 | 0.013997 | -0.057920 | 0.012376 | -0.010151 | 0.010264 | 0.025599 | 0.020580 | 0.002019 | 0.018656 | 23.514 | No |

**Table S572:** Myopia → Cigarettes per day (2 SNPs, 0 at the stricter selection threshold)

| | | | | Exposure | | | | | | Outcome | | | | | | | |
|---|---|---|---|---|---|---|---|---|---|---|---|---|---|---|---|---|---|
| SNP | Chr | Position (bp) | EA/OA | $\hat{\gamma}_o$ | SE | $\hat{\gamma}_f$ | SE | $\hat{\gamma}_m$ | SE | $\hat{\beta}_o$ | SE | $\hat{\beta}_f$ | SE | $\hat{\beta}_m$ | SE | $F$ | Strict |
| rs62495023 | 8 | 22740378 | C/T | -0.050331 | 0.010480 | 0.037031 | 0.018325 | 0.055758 | 0.016917 | -0.002077 | 0.025115 | 0.046772 | 0.052865 | -0.061198 | 0.049540 | 23.065 | No |
| rs4550514 | 17 | 61583856 | C/T | 0.038638 | 0.007968 | -0.019610 | 0.013997 | -0.057920 | 0.012376 | -0.024248 | 0.019178 | 0.007134 | 0.041028 | 0.023971 | 0.037287 | 23.514 | No |

**Table S573:** Myopia → Cognitive performance (2 SNPs, 0 at the stricter selection threshold)

| | | | | Exposure | | | | | | Outcome | | | | | | | |
|---|---|---|---|---|---|---|---|---|---|---|---|---|---|---|---|---|---|
| SNP | Chr | Position (bp) | EA/OA | $\hat{\gamma}_o$ | SE | $\hat{\gamma}_f$ | SE | $\hat{\gamma}_m$ | SE | $\hat{\beta}_o$ | SE | $\hat{\beta}_f$ | SE | $\hat{\beta}_m$ | SE | $F$ | Strict |
| rs62495023 | 8 | 22740378 | C/T | -0.050331 | 0.010480 | 0.037031 | 0.018325 | 0.055758 | 0.016917 | -0.050185 | 0.021938 | 0.084411 | 0.042092 | 0.016840 | 0.039980 | 23.065 | No |
| rs4550514 | 17 | 61583856 | C/T | 0.038638 | 0.007968 | -0.019610 | 0.013997 | -0.057920 | 0.012376 | -0.007366 | 0.016612 | -0.033504 | 0.032888 | 0.038935 | 0.029878 | 23.514 | No |

**Table S574:** Myopia → Depressive symptoms (2 SNPs, 0 at the stricter selection threshold)

| | | | | Exposure | | | | | | Outcome | | | | | | | |
|---|---|---|---|---|---|---|---|---|---|---|---|---|---|---|---|---|---|
| SNP | Chr | Position (bp) | EA/OA | $\hat{\gamma}_o$ | SE | $\hat{\gamma}_f$ | SE | $\hat{\gamma}_m$ | SE | $\hat{\beta}_o$ | SE | $\hat{\beta}_f$ | SE | $\hat{\beta}_m$ | SE | $F$ | Strict |
| rs62495023 | 8 | 22740378 | C/T | -0.050331 | 0.010480 | 0.037031 | 0.018325 | 0.055758 | 0.016917 | -0.007029 | 0.014550 | 0.011517 | 0.028961 | 0.009161 | 0.026981 | 23.065 | No |
| rs4550514 | 17 | 61583856 | C/T | 0.038638 | 0.007968 | -0.019610 | 0.013997 | -0.057920 | 0.012376 | 0.017285 | 0.011082 | -0.000380 | 0.022059 | -0.033092 | 0.019930 | 23.514 | No |

**Table S575:** Myopia → Diastolic blood pressure (2 SNPs, 0 at the stricter selection threshold)

| | | | | Exposure | | | | | | Outcome | | | | | | | |
|---|---|---|---|---|---|---|---|---|---|---|---|---|---|---|---|---|---|
| SNP | Chr | Position (bp) | EA/OA | $\hat{\gamma}_o$ | SE | $\hat{\gamma}_f$ | SE | $\hat{\gamma}_m$ | SE | $\hat{\beta}_o$ | SE | $\hat{\beta}_f$ | SE | $\hat{\beta}_m$ | SE | $F$ | Strict |
| rs62495023 | 8 | 22740378 | C/T | -0.050331 | 0.010480 | 0.037031 | 0.018325 | 0.055758 | 0.016917 | 0.002794 | 0.014072 | -0.015058 | 0.028320 | -0.000392 | 0.026495 | 23.065 | No |
| rs4550514 | 17 | 61583856 | C/T | 0.038638 | 0.007968 | -0.019610 | 0.013997 | -0.057920 | 0.012376 | 0.000777 | 0.010632 | -0.010016 | 0.021377 | 0.022494 | 0.019369 | 23.514 | No |

**Table S576:** Myopia → Drinks per week (2 SNPs, 0 at the stricter selection threshold)

| | | | | Exposure | | | | | | Outcome | | | | | | | |
|---|---|---|---|---|---|---|---|---|---|---|---|---|---|---|---|---|---|
| SNP | Chr | Position (bp) | EA/OA | $\hat{\gamma}_o$ | SE | $\hat{\gamma}_f$ | SE | $\hat{\gamma}_m$ | SE | $\hat{\beta}_o$ | SE | $\hat{\beta}_f$ | SE | $\hat{\beta}_m$ | SE | $F$ | Strict |
| rs62495023 | 8 | 22740378 | C/T | -0.050331 | 0.010480 | 0.037031 | 0.018325 | 0.055758 | 0.016917 | -0.068858 | 0.024296 | 0.095693 | 0.048903 | 0.053342 | 0.045736 | 23.065 | No |
| rs4550514 | 17 | 61583856 | C/T | 0.038638 | 0.007968 | -0.019610 | 0.013997 | -0.057920 | 0.012376 | -0.022132 | 0.018865 | 0.057051 | 0.037608 | -0.017180 | 0.034044 | 23.514 | No |

**Table S577:** Myopia → Eczema (2 SNPs, 0 at the stricter selection threshold)

| | | | | Exposure | | | | | | Outcome | | | | | | | |
|---|---|---|---|---|---|---|---|---|---|---|---|---|---|---|---|---|---|
| SNP | Chr | Position (bp) | EA/OA | $\hat{\gamma}_o$ | SE | $\hat{\gamma}_f$ | SE | $\hat{\gamma}_m$ | SE | $\hat{\beta}_o$ | SE | $\hat{\beta}_f$ | SE | $\hat{\beta}_m$ | SE | $F$ | Strict |
| rs62495023 | 8 | 22740378 | C/T | -0.050331 | 0.010480 | 0.037031 | 0.018325 | 0.055758 | 0.016917 | 0.003908 | 0.002605 | -0.005178 | 0.005223 | -0.003012 | 0.004879 | 23.065 | No |
| rs4550514 | 17 | 61583856 | C/T | 0.038638 | 0.007968 | -0.019610 | 0.013997 | -0.057920 | 0.012376 | -0.000754 | 0.001985 | -0.001398 | 0.003952 | 0.001996 | 0.003554 | 23.514 | No |

**Table S578:** Myopia $\rightarrow$ Educational attainment (2 SNPs, 0 at the stricter selection threshold)

| | | | | Exposure | | | | | | Outcome | | | | | | | |
|---|---|---|---|---|---|---|---|---|---|---|---|---|---|---|---|---|---|
| SNP | Chr | Position (bp) | EA/OA | $\hat{\gamma}_o$ | SE | $\hat{\gamma}_f$ | SE | $\hat{\gamma}_m$ | SE | $\hat{\beta}_o$ | SE | $\hat{\beta}_f$ | SE | $\hat{\beta}_m$ | SE | $F$ | Strict |
| rs62495023 | 8 | 22740378 | C/T | -0.050331 | 0.010480 | 0.037031 | 0.018325 | 0.055758 | 0.016917 | -0.030437 | 0.012956 | 0.039413 | 0.025674 | 0.026326 | 0.024016 | 23.065 | No |
| rs4550514 | 17 | 61583856 | C/T | 0.038638 | 0.007968 | -0.019610 | 0.013997 | -0.057920 | 0.012376 | 0.000779 | 0.009699 | 0.008229 | 0.019271 | -0.018845 | 0.017494 | 23.514 | No |

**Table S579:** Myopia $\rightarrow$ Ever smoked (2 SNPs, 0 at the stricter selection threshold)

| | | | | Exposure | | | | | | Outcome | | | | | | | |
|---|---|---|---|---|---|---|---|---|---|---|---|---|---|---|---|---|---|
| SNP | Chr | Position (bp) | EA/OA | $\hat{\gamma}_o$ | SE | $\hat{\gamma}_f$ | SE | $\hat{\gamma}_m$ | SE | $\hat{\beta}_o$ | SE | $\hat{\beta}_f$ | SE | $\hat{\beta}_m$ | SE | $F$ | Strict |
| rs62495023 | 8 | 22740378 | C/T | -0.050331 | 0.010480 | 0.037031 | 0.018325 | 0.055758 | 0.016917 | 0.006908 | 0.006920 | 0.002378 | 0.013938 | -0.012074 | 0.013022 | 23.065 | No |
| rs4550514 | 17 | 61583856 | C/T | 0.038638 | 0.007968 | -0.019610 | 0.013997 | -0.057920 | 0.012376 | -0.005654 | 0.005232 | 0.005175 | 0.010523 | 0.002846 | 0.009524 | 23.514 | No |

**Table S580:** Myopia $\rightarrow$ Ever used cannabis (2 SNPs, 0 at the stricter selection threshold)

| | | | | Exposure | | | | | | Outcome | | | | | | | |
|---|---|---|---|---|---|---|---|---|---|---|---|---|---|---|---|---|---|
| SNP | Chr | Position (bp) | EA/OA | $\hat{\gamma}_o$ | SE | $\hat{\gamma}_f$ | SE | $\hat{\gamma}_m$ | SE | $\hat{\beta}_o$ | SE | $\hat{\beta}_f$ | SE | $\hat{\beta}_m$ | SE | $F$ | Strict |
| rs62495023 | 8 | 22740378 | C/T | -0.050331 | 0.010480 | 0.037031 | 0.018325 | 0.055758 | 0.016917 | 0.009441 | 0.009482 | -0.015138 | 0.019150 | 0.001791 | 0.017930 | 23.065 | No |
| rs4550514 | 17 | 61583856 | C/T | 0.038638 | 0.007968 | -0.019610 | 0.013997 | -0.057920 | 0.012376 | -0.007749 | 0.007356 | 0.035298 | 0.014731 | -0.020748 | 0.013341 | 23.514 | No |

**Table S581:** Myopia $\rightarrow$ $FEV_1$ (2 SNPs, 0 at the stricter selection threshold)

| | | | | Exposure | | | | | | Outcome | | | | | | | |
|---|---|---|---|---|---|---|---|---|---|---|---|---|---|---|---|---|---|
| SNP | Chr | Position (bp) | EA/OA | $\hat{\gamma}_o$ | SE | $\hat{\gamma}_f$ | SE | $\hat{\gamma}_m$ | SE | $\hat{\beta}_o$ | SE | $\hat{\beta}_f$ | SE | $\hat{\beta}_m$ | SE | $F$ | Strict |
| rs62495023 | 8 | 22740378 | C/T | -0.050331 | 0.010480 | 0.037031 | 0.018325 | 0.055758 | 0.016917 | 0.004497 | 0.013089 | -0.015328 | 0.026090 | 0.005283 | 0.024305 | 23.065 | No |
| rs4550514 | 17 | 61583856 | C/T | 0.038638 | 0.007968 | -0.019610 | 0.013997 | -0.057920 | 0.012376 | 0.003214 | 0.009901 | 0.018977 | 0.019679 | -0.024920 | 0.017778 | 23.514 | No |

**Table S582:** Myopia $\rightarrow$ Hay fever (2 SNPs, 0 at the stricter selection threshold)

| | | | | Exposure | | | | | | Outcome | | | | | | | |
|---|---|---|---|---|---|---|---|---|---|---|---|---|---|---|---|---|---|
| SNP | Chr | Position (bp) | EA/OA | $\hat{\gamma}_o$ | SE | $\hat{\gamma}_f$ | SE | $\hat{\gamma}_m$ | SE | $\hat{\beta}_o$ | SE | $\hat{\beta}_f$ | SE | $\hat{\beta}_m$ | SE | $F$ | Strict |
| rs62495023 | 8 | 22740378 | C/T | -0.050331 | 0.010480 | 0.037031 | 0.018325 | 0.055758 | 0.016917 | 0.000015 | 0.005667 | -0.007100 | 0.011537 | 0.007807 | 0.010825 | 23.065 | No |
| rs4550514 | 17 | 61583856 | C/T | 0.038638 | 0.007968 | -0.019610 | 0.013997 | -0.057920 | 0.012376 | 0.000122 | 0.004311 | 0.003837 | 0.008722 | -0.005850 | 0.007917 | 23.514 | No |

**Table S583:** Myopia → HDL cholesterol (2 SNPs, 0 at the stricter selection threshold)

| | | | | Exposure | | | | | | Outcome | | | | | | | |
|---|---|---|---|---|---|---|---|---|---|---|---|---|---|---|---|---|---|
| SNP | Chr | Position (bp) | EA/OA | $\hat{\gamma}_o$ | SE | $\hat{\gamma}_f$ | SE | $\hat{\gamma}_m$ | SE | $\hat{\beta}_o$ | SE | $\hat{\beta}_f$ | SE | $\hat{\beta}_m$ | SE | $F$ | Strict |
| rs62495023 | 8 | 22740378 | C/T | -0.050331 | 0.010480 | 0.037031 | 0.018325 | 0.055758 | 0.016917 | -0.019609 | 0.014793 | 0.017216 | 0.029835 | 0.017187 | 0.027867 | 23.065 | No |
| rs4550514 | 17 | 61583856 | C/T | 0.038638 | 0.007968 | -0.019610 | 0.013997 | -0.057920 | 0.012376 | -0.010452 | 0.011170 | 0.027901 | 0.022339 | -0.013801 | 0.020271 | 23.514 | No |

**Table S584:** Myopia → Height (2 SNPs, 0 at the stricter selection threshold)

| | | | | Exposure | | | | | | Outcome | | | | | | | |
|---|---|---|---|---|---|---|---|---|---|---|---|---|---|---|---|---|---|
| SNP | Chr | Position (bp) | EA/OA | $\hat{\gamma}_o$ | SE | $\hat{\gamma}_f$ | SE | $\hat{\gamma}_m$ | SE | $\hat{\beta}_o$ | SE | $\hat{\beta}_f$ | SE | $\hat{\beta}_m$ | SE | $F$ | Strict |
| rs62495023 | 8 | 22740378 | C/T | -0.050331 | 0.010480 | 0.037031 | 0.018325 | 0.055758 | 0.016917 | 0.001105 | 0.011714 | 0.010811 | 0.023000 | -0.004072 | 0.021525 | 23.065 | No |
| rs4550514 | 17 | 61583856 | C/T | 0.038638 | 0.007968 | -0.019610 | 0.013997 | -0.057920 | 0.012376 | 0.001641 | 0.008726 | 0.007783 | 0.017171 | -0.014467 | 0.015635 | 23.514 | No |

**Table S585:** Myopia → Hourly income (2 SNPs, 0 at the stricter selection threshold)

| | | | | Exposure | | | | | | Outcome | | | | | | | |
|---|---|---|---|---|---|---|---|---|---|---|---|---|---|---|---|---|---|
| SNP | Chr | Position (bp) | EA/OA | $\hat{\gamma}_o$ | SE | $\hat{\gamma}_f$ | SE | $\hat{\gamma}_m$ | SE | $\hat{\beta}_o$ | SE | $\hat{\beta}_f$ | SE | $\hat{\beta}_m$ | SE | $F$ | Strict |
| rs62495023 | 8 | 22740378 | C/T | -0.050331 | 0.010480 | 0.037031 | 0.018325 | 0.055758 | 0.016917 | -0.029137 | 0.016896 | 0.014616 | 0.030986 | 0.056007 | 0.028532 | 23.065 | No |
| rs4550514 | 17 | 61583856 | C/T | 0.038638 | 0.007968 | -0.019610 | 0.013997 | -0.057920 | 0.012376 | 0.013048 | 0.012829 | 0.006015 | 0.023580 | -0.034771 | 0.020938 | 23.514 | No |

**Table S586:** Myopia → Household income (2 SNPs, 0 at the stricter selection threshold)

| | | | | Exposure | | | | | | Outcome | | | | | | | |
|---|---|---|---|---|---|---|---|---|---|---|---|---|---|---|---|---|---|
| SNP | Chr | Position (bp) | EA/OA | $\hat{\gamma}_o$ | SE | $\hat{\gamma}_f$ | SE | $\hat{\gamma}_m$ | SE | $\hat{\beta}_o$ | SE | $\hat{\beta}_f$ | SE | $\hat{\beta}_m$ | SE | $F$ | Strict |
| rs62495023 | 8 | 22740378 | C/T | -0.050331 | 0.010480 | 0.037031 | 0.018325 | 0.055758 | 0.016917 | -0.010978 | 0.013802 | -0.025967 | 0.027151 | 0.056451 | 0.025345 | 23.065 | No |
| rs4550514 | 17 | 61583856 | C/T | 0.038638 | 0.007968 | -0.019610 | 0.013997 | -0.057920 | 0.012376 | -0.006556 | 0.010425 | 0.015708 | 0.020506 | -0.004258 | 0.018527 | 23.514 | No |

**Table S587:** Myopia → Migraine (2 SNPs, 0 at the stricter selection threshold)

| | | | | Exposure | | | | | | Outcome | | | | | | | |
|---|---|---|---|---|---|---|---|---|---|---|---|---|---|---|---|---|---|
| SNP | Chr | Position (bp) | EA/OA | $\hat{\gamma}_o$ | SE | $\hat{\gamma}_f$ | SE | $\hat{\gamma}_m$ | SE | $\hat{\beta}_o$ | SE | $\hat{\beta}_f$ | SE | $\hat{\beta}_m$ | SE | $F$ | Strict |
| rs62495023 | 8 | 22740378 | C/T | -0.050331 | 0.010480 | 0.037031 | 0.018325 | 0.055758 | 0.016917 | 0.000188 | 0.004491 | -0.013482 | 0.008973 | 0.014836 | 0.008359 | 23.065 | No |
| rs4550514 | 17 | 61583856 | C/T | 0.038638 | 0.007968 | -0.019610 | 0.013997 | -0.057920 | 0.012376 | 0.001653 | 0.003419 | -0.005015 | 0.006799 | 0.003538 | 0.006140 | 23.514 | No |

**Table S588:** Myopia $\rightarrow$ Morningness (2 SNPs, 0 at the stricter selection threshold)

| | | | | Exposure | | | | | | Outcome | | | | | | | |
|---|---|---|---|---|---|---|---|---|---|---|---|---|---|---|---|---|---|
| SNP | Chr | Position (bp) | EA/OA | $\hat{\gamma}_o$ | SE | $\hat{\gamma}_f$ | SE | $\hat{\gamma}_m$ | SE | $\hat{\beta}_o$ | SE | $\hat{\beta}_f$ | SE | $\hat{\beta}_m$ | SE | $F$ | Strict |
| rs62495023 | 8 | 22740378 | C/T | -0.050331 | 0.010480 | 0.037031 | 0.018325 | 0.055758 | 0.016917 | 0.011951 | 0.014151 | 0.000324 | 0.028261 | -0.036978 | 0.026380 | 23.065 | No |
| rs4550514 | 17 | 61583856 | C/T | 0.038638 | 0.007968 | -0.019610 | 0.013997 | -0.057920 | 0.012376 | 0.003800 | 0.010742 | -0.021436 | 0.021356 | 0.014568 | 0.019300 | 23.514 | No |

**Table S589:** Myopia $\rightarrow$ Neuroticism (2 SNPs, 0 at the stricter selection threshold)

| | | | | Exposure | | | | | | Outcome | | | | | | | |
|---|---|---|---|---|---|---|---|---|---|---|---|---|---|---|---|---|---|
| SNP | Chr | Position (bp) | EA/OA | $\hat{\gamma}_o$ | SE | $\hat{\gamma}_f$ | SE | $\hat{\gamma}_m$ | SE | $\hat{\beta}_o$ | SE | $\hat{\beta}_f$ | SE | $\hat{\beta}_m$ | SE | $F$ | Strict |
| rs62495023 | 8 | 22740378 | C/T | -0.050331 | 0.010480 | 0.037031 | 0.018325 | 0.055758 | 0.016917 | -0.008017 | 0.015583 | 0.010148 | 0.030719 | 0.013087 | 0.028691 | 23.065 | No |
| rs4550514 | 17 | 61583856 | C/T | 0.038638 | 0.007968 | -0.019610 | 0.013997 | -0.057920 | 0.012376 | 0.002723 | 0.011832 | 0.031803 | 0.023322 | -0.035293 | 0.020988 | 23.514 | No |

**Table S590:** Myopia $\rightarrow$ Non-HDL cholesterol (2 SNPs, 0 at the stricter selection threshold)

| | | | | Exposure | | | | | | Outcome | | | | | | | |
|---|---|---|---|---|---|---|---|---|---|---|---|---|---|---|---|---|---|
| SNP | Chr | Position (bp) | EA/OA | $\hat{\gamma}_o$ | SE | $\hat{\gamma}_f$ | SE | $\hat{\gamma}_m$ | SE | $\hat{\beta}_o$ | SE | $\hat{\beta}_f$ | SE | $\hat{\beta}_m$ | SE | $F$ | Strict |
| rs62495023 | 8 | 22740378 | C/T | -0.050331 | 0.010480 | 0.037031 | 0.018325 | 0.055758 | 0.016917 | 0.006173 | 0.014313 | -0.066613 | 0.028755 | 0.052163 | 0.026879 | 23.065 | No |
| rs4550514 | 17 | 61583856 | C/T | 0.038638 | 0.007968 | -0.019610 | 0.013997 | -0.057920 | 0.012376 | 0.017004 | 0.010833 | -0.015831 | 0.021627 | -0.013704 | 0.019574 | 23.514 | No |

**Table S591:** Myopia $\rightarrow$ Number of children (2 SNPs, 0 at the stricter selection threshold)

| | | | | Exposure | | | | | | Outcome | | | | | | | |
|---|---|---|---|---|---|---|---|---|---|---|---|---|---|---|---|---|---|
| SNP | Chr | Position (bp) | EA/OA | $\hat{\gamma}_o$ | SE | $\hat{\gamma}_f$ | SE | $\hat{\gamma}_m$ | SE | $\hat{\beta}_o$ | SE | $\hat{\beta}_f$ | SE | $\hat{\beta}_m$ | SE | $F$ | Strict |
| rs62495023 | 8 | 22740378 | C/T | -0.050331 | 0.010480 | 0.037031 | 0.018325 | 0.055758 | 0.016917 | -0.005400 | 0.014012 | -0.011780 | 0.027999 | 0.006985 | 0.026139 | 23.065 | No |
| rs4550514 | 17 | 61583856 | C/T | 0.038638 | 0.007968 | -0.019610 | 0.013997 | -0.057920 | 0.012376 | -0.019277 | 0.010630 | 0.022911 | 0.021162 | 0.019211 | 0.019130 | 23.514 | No |

**Table S592:** Myopia $\rightarrow$ Self-rated health (2 SNPs, 0 at the stricter selection threshold)

| | | | | Exposure | | | | | | Outcome | | | | | | | |
|---|---|---|---|---|---|---|---|---|---|---|---|---|---|---|---|---|---|
| SNP | Chr | Position (bp) | EA/OA | $\hat{\gamma}_o$ | SE | $\hat{\gamma}_f$ | SE | $\hat{\gamma}_m$ | SE | $\hat{\beta}_o$ | SE | $\hat{\beta}_f$ | SE | $\hat{\beta}_m$ | SE | $F$ | Strict |
| rs62495023 | 8 | 22740378 | C/T | -0.050331 | 0.010480 | 0.037031 | 0.018325 | 0.055758 | 0.016917 | 0.009633 | 0.014084 | -0.029848 | 0.028118 | 0.011037 | 0.026242 | 23.065 | No |
| rs4550514 | 17 | 61583856 | C/T | 0.038638 | 0.007968 | -0.019610 | 0.013997 | -0.057920 | 0.012376 | -0.015332 | 0.010671 | -0.004925 | 0.021221 | 0.035312 | 0.019185 | 23.514 | No |

**Table S593:** Myopia $\rightarrow$ Subjective well-being (2 SNPs, 0 at the stricter selection threshold)

| | | | | Exposure | | | | | | Outcome | | | | | | | |
|---|---|---|---|---|---|---|---|---|---|---|---|---|---|---|---|---|---|
| SNP | Chr | Position (bp) | EA/OA | $\hat{\gamma}_o$ | SE | $\hat{\gamma}_f$ | SE | $\hat{\gamma}_m$ | SE | $\hat{\beta}_o$ | SE | $\hat{\beta}_f$ | SE | $\hat{\beta}_m$ | SE | $F$ | Strict |
| rs62495023 | 8 | 22740378 | C/T | -0.050331 | 0.010480 | 0.037031 | 0.018325 | 0.055758 | 0.016917 | -0.011317 | 0.022612 | 0.020070 | 0.043622 | 0.003476 | 0.041417 | 23.065 | No |
| rs4550514 | 17 | 61583856 | C/T | 0.038638 | 0.007968 | -0.019610 | 0.013997 | -0.057920 | 0.012376 | -0.041914 | 0.017248 | 0.075516 | 0.034165 | 0.005880 | 0.031010 | 23.514 | No |

**Table S594:** Myopia $\rightarrow$ Systolic blood pressure (2 SNPs, 0 at the stricter selection threshold)

| | | | | Exposure | | | | | | Outcome | | | | | | | |
|---|---|---|---|---|---|---|---|---|---|---|---|---|---|---|---|---|---|
| SNP | Chr | Position (bp) | EA/OA | $\hat{\gamma}_o$ | SE | $\hat{\gamma}_f$ | SE | $\hat{\gamma}_m$ | SE | $\hat{\beta}_o$ | SE | $\hat{\beta}_f$ | SE | $\hat{\beta}_m$ | SE | $F$ | Strict |
| rs62495023 | 8 | 22740378 | C/T | -0.050331 | 0.010480 | 0.037031 | 0.018325 | 0.055758 | 0.016917 | 0.003364 | 0.014075 | -0.007562 | 0.028248 | -0.008147 | 0.026428 | 23.065 | No |
| rs4550514 | 17 | 61583856 | C/T | 0.038638 | 0.007968 | -0.019610 | 0.013997 | -0.057920 | 0.012376 | -0.009462 | 0.010636 | 0.012696 | 0.021322 | 0.019234 | 0.019307 | 23.514 | No |

### Neuroticism

**Table S595:** Neuroticism $\rightarrow$ Age at first birth (2 SNPs, 0 at the stricter selection threshold)

| | | | | Exposure | | | | | | Outcome | | | | | | | |
|---|---|---|---|---|---|---|---|---|---|---|---|---|---|---|---|---|---|
| SNP | Chr | Position (bp) | EA/OA | $\hat{\gamma}_o$ | SE | $\hat{\gamma}_f$ | SE | $\hat{\gamma}_m$ | SE | $\hat{\beta}_o$ | SE | $\hat{\beta}_f$ | SE | $\hat{\beta}_m$ | SE | $F$ | Strict |
| rs7599666 | 2 | 13102084 | T/C | 0.085295 | 0.017185 | -0.098357 | 0.033921 | -0.063363 | 0.031421 | 0.003257 | 0.023513 | 0.033853 | 0.050482 | -0.048217 | 0.047070 | 24.635 | No |
| rs10488759 | 11 | 103491310 | C/T | -0.053870 | 0.011741 | 0.035891 | 0.023261 | 0.057983 | 0.021670 | 0.029958 | 0.016444 | -0.013308 | 0.034302 | -0.042269 | 0.031912 | 21.052 | No |

**Table S596:** Neuroticism $\rightarrow$ Age at menarche (2 SNPs, 0 at the stricter selection threshold)

| | | | | Exposure | | | | | | Outcome | | | | | | | |
|---|---|---|---|---|---|---|---|---|---|---|---|---|---|---|---|---|---|
| SNP | Chr | Position (bp) | EA/OA | $\hat{\gamma}_o$ | SE | $\hat{\gamma}_f$ | SE | $\hat{\gamma}_m$ | SE | $\hat{\beta}_o$ | SE | $\hat{\beta}_f$ | SE | $\hat{\beta}_m$ | SE | $F$ | Strict |
| rs7599666 | 2 | 13102084 | T/C | 0.085295 | 0.017185 | -0.098357 | 0.033921 | -0.063363 | 0.031421 | 0.027992 | 0.020310 | -0.071482 | 0.041043 | -0.000157 | 0.037899 | 24.635 | No |
| rs10488759 | 11 | 103491310 | C/T | -0.053870 | 0.011741 | 0.035891 | 0.023261 | 0.057983 | 0.021670 | 0.022874 | 0.014099 | -0.002522 | 0.027956 | -0.043440 | 0.025956 | 21.052 | No |

**Table S597:** Neuroticism $\rightarrow$ Asthma (2 SNPs, 0 at the stricter selection threshold)

| | | | | Exposure | | | | | | Outcome | | | | | | | |
|---|---|---|---|---|---|---|---|---|---|---|---|---|---|---|---|---|---|
| SNP | Chr | Position (bp) | EA/OA | $\hat{\gamma}_o$ | SE | $\hat{\gamma}_f$ | SE | $\hat{\gamma}_m$ | SE | $\hat{\beta}_o$ | SE | $\hat{\beta}_f$ | SE | $\hat{\beta}_m$ | SE | $F$ | Strict |
| rs7599666 | 2 | 13102084 | T/C | 0.085295 | 0.017185 | -0.098357 | 0.033921 | -0.063363 | 0.031421 | -0.007620 | 0.005777 | 0.005033 | 0.011520 | 0.006093 | 0.010678 | 24.635 | No |
| rs10488759 | 11 | 103491310 | C/T | -0.053870 | 0.011741 | 0.035891 | 0.023261 | 0.057983 | 0.021670 | -0.001745 | 0.003952 | 0.006101 | 0.007957 | -0.001749 | 0.007436 | 21.052 | No |

**Table S598:** Neuroticism $\rightarrow$ BMI (2 SNPs, 0 at the stricter selection threshold)

| | | | | Exposure | | | | | | Outcome | | | | | | | |
|---|---|---|---|---|---|---|---|---|---|---|---|---|---|---|---|---|---|
| SNP | Chr | Position (bp) | EA/OA | $\hat{\gamma}_o$ | SE | $\hat{\gamma}_f$ | SE | $\hat{\gamma}_m$ | SE | $\hat{\beta}_o$ | SE | $\hat{\beta}_f$ | SE | $\hat{\beta}_m$ | SE | $F$ | Strict |
| rs7599666 | 2 | 13102084 | T/C | 0.085295 | 0.017185 | -0.098357 | 0.033921 | -0.063363 | 0.031421 | 0.007204 | 0.014983 | 0.017341 | 0.030087 | -0.029480 | 0.027914 | 24.635 | No |
| rs10488759 | 11 | 103491310 | C/T | -0.053870 | 0.011741 | 0.035891 | 0.023261 | 0.057983 | 0.021670 | -0.010273 | 0.010261 | 0.013201 | 0.020798 | 0.000047 | 0.019445 | 21.052 | No |

**Table S599:** Neuroticism $\rightarrow$ Cigarettes per day (2 SNPs, 0 at the stricter selection threshold)

| | | | | Exposure | | | | | | Outcome | | | | | | | |
|---|---|---|---|---|---|---|---|---|---|---|---|---|---|---|---|---|---|
| SNP | Chr | Position (bp) | EA/OA | $\hat{\gamma}_o$ | SE | $\hat{\gamma}_f$ | SE | $\hat{\gamma}_m$ | SE | $\hat{\beta}_o$ | SE | $\hat{\beta}_f$ | SE | $\hat{\beta}_m$ | SE | $F$ | Strict |
| rs7599666 | 2 | 13102084 | T/C | 0.085295 | 0.017185 | -0.098357 | 0.033921 | -0.063363 | 0.031421 | -0.022712 | 0.028221 | 0.037843 | 0.060404 | -0.002125 | 0.057171 | 24.635 | No |
| rs10488759 | 11 | 103491310 | C/T | -0.053870 | 0.011741 | 0.035891 | 0.023261 | 0.057983 | 0.021670 | 0.012961 | 0.019020 | -0.025426 | 0.040195 | 0.008567 | 0.037746 | 21.052 | No |

**Table S600:** Neuroticism → Cognitive performance (2 SNPs, 0 at the stricter selection threshold)

| | | | | Exposure | | | | | | Outcome | | | | | | | |
|---|---|---|---|---|---|---|---|---|---|---|---|---|---|---|---|---|---|
| SNP | Chr | Position (bp) | EA/OA | $\hat{\gamma}_o$ | SE | $\hat{\gamma}_f$ | SE | $\hat{\gamma}_m$ | SE | $\hat{\beta}_o$ | SE | $\hat{\beta}_f$ | SE | $\hat{\beta}_m$ | SE | $F$ | Strict |
| rs7599666 | 2 | 13102084 | T/C | 0.085295 | 0.017185 | -0.098357 | 0.033921 | -0.063363 | 0.031421 | -0.015870 | 0.024207 | 0.009853 | 0.048411 | 0.007181 | 0.045544 | 24.635 | No |
| rs10488759 | 11 | 103491310 | C/T | -0.053870 | 0.011741 | 0.035891 | 0.023261 | 0.057983 | 0.021670 | -0.017198 | 0.016673 | -0.010358 | 0.033159 | 0.044854 | 0.031181 | 21.052 | No |

**Table S601:** Neuroticism → Depressive symptoms (2 SNPs, 0 at the stricter selection threshold)

| | | | | Exposure | | | | | | Outcome | | | | | | | |
|---|---|---|---|---|---|---|---|---|---|---|---|---|---|---|---|---|---|
| SNP | Chr | Position (bp) | EA/OA | $\hat{\gamma}_o$ | SE | $\hat{\gamma}_f$ | SE | $\hat{\gamma}_m$ | SE | $\hat{\beta}_o$ | SE | $\hat{\beta}_f$ | SE | $\hat{\beta}_m$ | SE | $F$ | Strict |
| rs7599666 | 2 | 13102084 | T/C | 0.085295 | 0.017185 | -0.098357 | 0.033921 | -0.063363 | 0.031421 | 0.049018 | 0.016081 | -0.081597 | 0.032009 | -0.013829 | 0.029709 | 24.635 | No |
| rs10488759 | 11 | 103491310 | C/T | -0.053870 | 0.011741 | 0.035891 | 0.023261 | 0.057983 | 0.021670 | -0.024033 | 0.010991 | 0.022387 | 0.022111 | 0.018211 | 0.020627 | 21.052 | No |

**Table S602:** Neuroticism → Diastolic blood pressure (2 SNPs, 0 at the stricter selection threshold)

| | | | | Exposure | | | | | | Outcome | | | | | | | |
|---|---|---|---|---|---|---|---|---|---|---|---|---|---|---|---|---|---|
| SNP | Chr | Position (bp) | EA/OA | $\hat{\gamma}_o$ | SE | $\hat{\gamma}_f$ | SE | $\hat{\gamma}_m$ | SE | $\hat{\beta}_o$ | SE | $\hat{\beta}_f$ | SE | $\hat{\beta}_m$ | SE | $F$ | Strict |
| rs7599666 | 2 | 13102084 | T/C | 0.085295 | 0.017185 | -0.098357 | 0.033921 | -0.063363 | 0.031421 | -0.000557 | 0.015483 | 0.021759 | 0.031225 | -0.006322 | 0.028944 | 24.635 | No |
| rs10488759 | 11 | 103491310 | C/T | -0.053870 | 0.011741 | 0.035891 | 0.023261 | 0.057983 | 0.021670 | -0.007802 | 0.010599 | -0.004268 | 0.021567 | 0.022174 | 0.020184 | 21.052 | No |

**Table S603:** Neuroticism → Drinks per week (2 SNPs, 0 at the stricter selection threshold)

| | | | | Exposure | | | | | | Outcome | | | | | | | |
|---|---|---|---|---|---|---|---|---|---|---|---|---|---|---|---|---|---|
| SNP | Chr | Position (bp) | EA/OA | $\hat{\gamma}_o$ | SE | $\hat{\gamma}_f$ | SE | $\hat{\gamma}_m$ | SE | $\hat{\beta}_o$ | SE | $\hat{\beta}_f$ | SE | $\hat{\beta}_m$ | SE | $F$ | Strict |
| rs7599666 | 2 | 13102084 | T/C | 0.085295 | 0.017185 | -0.098357 | 0.033921 | -0.063363 | 0.031421 | 0.011156 | 0.027464 | 0.015645 | 0.054792 | -0.031420 | 0.051274 | 24.635 | No |
| rs10488759 | 11 | 103491310 | C/T | -0.053870 | 0.011741 | 0.035891 | 0.023261 | 0.057983 | 0.021670 | 0.016591 | 0.018735 | -0.043780 | 0.038348 | 0.004931 | 0.035743 | 21.052 | No |

**Table S604:** Neuroticism → Eczema (2 SNPs, 0 at the stricter selection threshold)

| | | | | Exposure | | | | | | Outcome | | | | | | | |
|---|---|---|---|---|---|---|---|---|---|---|---|---|---|---|---|---|---|
| SNP | Chr | Position (bp) | EA/OA | $\hat{\gamma}_o$ | SE | $\hat{\gamma}_f$ | SE | $\hat{\gamma}_m$ | SE | $\hat{\beta}_o$ | SE | $\hat{\beta}_f$ | SE | $\hat{\beta}_m$ | SE | $F$ | Strict |
| rs7599666 | 2 | 13102084 | T/C | 0.085295 | 0.017185 | -0.098357 | 0.033921 | -0.063363 | 0.031421 | 0.000389 | 0.002858 | 0.006428 | 0.005699 | -0.008731 | 0.005280 | 24.635 | No |
| rs10488759 | 11 | 103491310 | C/T | -0.053870 | 0.011741 | 0.035891 | 0.023261 | 0.057983 | 0.021670 | -0.001418 | 0.001963 | -0.004415 | 0.003943 | 0.006550 | 0.003678 | 21.052 | No |

**Table S605:** Neuroticism $\rightarrow$ Educational attainment (2 SNPs, 0 at the stricter selection threshold)

| | | | | Exposure | | | | | | Outcome | | | | | | | |
|---|---|---|---|---|---|---|---|---|---|---|---|---|---|---|---|---|---|
| SNP | Chr | Position (bp) | EA/OA | $\hat{\gamma}_o$ | SE | $\hat{\gamma}_f$ | SE | $\hat{\gamma}_m$ | SE | $\hat{\beta}_o$ | SE | $\hat{\beta}_f$ | SE | $\hat{\beta}_m$ | SE | $F$ | Strict |
| rs7599666 | 2 | 13102084 | T/C | 0.085295 | 0.017185 | -0.098357 | 0.033921 | -0.063363 | 0.031421 | 0.001541 | 0.014204 | 0.011912 | 0.028216 | -0.015727 | 0.026223 | 24.635 | No |
| rs10488759 | 11 | 103491310 | C/T | -0.053870 | 0.011741 | 0.035891 | 0.023261 | 0.057983 | 0.021670 | 0.014108 | 0.009743 | -0.033936 | 0.019497 | 0.008735 | 0.018269 | 21.052 | No |

**Table S606:** Neuroticism $\rightarrow$ Ever smoked (2 SNPs, 0 at the stricter selection threshold)

| | | | | Exposure | | | | | | Outcome | | | | | | | |
|---|---|---|---|---|---|---|---|---|---|---|---|---|---|---|---|---|---|
| SNP | Chr | Position (bp) | EA/OA | $\hat{\gamma}_o$ | SE | $\hat{\gamma}_f$ | SE | $\hat{\gamma}_m$ | SE | $\hat{\beta}_o$ | SE | $\hat{\beta}_f$ | SE | $\hat{\beta}_m$ | SE | $F$ | Strict |
| rs7599666 | 2 | 13102084 | T/C | 0.085295 | 0.017185 | -0.098357 | 0.033921 | -0.063363 | 0.031421 | 0.006534 | 0.007631 | 0.006452 | 0.015336 | -0.016380 | 0.014228 | 24.635 | No |
| rs10488759 | 11 | 103491310 | C/T | -0.053870 | 0.011741 | 0.035891 | 0.023261 | 0.057983 | 0.021670 | -0.008132 | 0.005212 | 0.027938 | 0.010602 | -0.012940 | 0.009913 | 21.052 | No |

**Table S607:** Neuroticism $\rightarrow$ Ever used cannabis (2 SNPs, 0 at the stricter selection threshold)

| | | | | Exposure | | | | | | Outcome | | | | | | | |
|---|---|---|---|---|---|---|---|---|---|---|---|---|---|---|---|---|---|
| SNP | Chr | Position (bp) | EA/OA | $\hat{\gamma}_o$ | SE | $\hat{\gamma}_f$ | SE | $\hat{\gamma}_m$ | SE | $\hat{\beta}_o$ | SE | $\hat{\beta}_f$ | SE | $\hat{\beta}_m$ | SE | $F$ | Strict |
| rs7599666 | 2 | 13102084 | T/C | 0.085295 | 0.017185 | -0.098357 | 0.033921 | -0.063363 | 0.031421 | -0.006751 | 0.010711 | 0.005663 | 0.021438 | 0.006788 | 0.020068 | 24.635 | No |
| rs10488759 | 11 | 103491310 | C/T | -0.053870 | 0.011741 | 0.035891 | 0.023261 | 0.057983 | 0.021670 | -0.004759 | 0.007312 | 0.010171 | 0.015021 | 0.003538 | 0.013999 | 21.052 | No |

**Table S608:** Neuroticism $\rightarrow$ $FEV_1$ (2 SNPs, 0 at the stricter selection threshold)

| | | | | Exposure | | | | | | Outcome | | | | | | | |
|---|---|---|---|---|---|---|---|---|---|---|---|---|---|---|---|---|---|
| SNP | Chr | Position (bp) | EA/OA | $\hat{\gamma}_o$ | SE | $\hat{\gamma}_f$ | SE | $\hat{\gamma}_m$ | SE | $\hat{\beta}_o$ | SE | $\hat{\beta}_f$ | SE | $\hat{\beta}_m$ | SE | $F$ | Strict |
| rs7599666 | 2 | 13102084 | T/C | 0.085295 | 0.017185 | -0.098357 | 0.033921 | -0.063363 | 0.031421 | 0.004863 | 0.014431 | -0.027066 | 0.028756 | 0.018868 | 0.026580 | 24.635 | No |
| rs10488759 | 11 | 103491310 | C/T | -0.053870 | 0.011741 | 0.035891 | 0.023261 | 0.057983 | 0.021670 | 0.005050 | 0.009849 | -0.001699 | 0.019816 | -0.009034 | 0.018493 | 21.052 | No |

**Table S609:** Neuroticism $\rightarrow$ Hay fever (2 SNPs, 0 at the stricter selection threshold)

| | | | | Exposure | | | | | | Outcome | | | | | | | |
|---|---|---|---|---|---|---|---|---|---|---|---|---|---|---|---|---|---|
| SNP | Chr | Position (bp) | EA/OA | $\hat{\gamma}_o$ | SE | $\hat{\gamma}_f$ | SE | $\hat{\gamma}_m$ | SE | $\hat{\beta}_o$ | SE | $\hat{\beta}_f$ | SE | $\hat{\beta}_m$ | SE | $F$ | Strict |
| rs7599666 | 2 | 13102084 | T/C | 0.085295 | 0.017185 | -0.098357 | 0.033921 | -0.063363 | 0.031421 | 0.006593 | 0.006240 | -0.002767 | 0.012705 | -0.014567 | 0.011891 | 24.635 | No |
| rs10488759 | 11 | 103491310 | C/T | -0.053870 | 0.011741 | 0.035891 | 0.023261 | 0.057983 | 0.021670 | -0.001112 | 0.004267 | -0.009100 | 0.008775 | 0.009645 | 0.008242 | 21.052 | No |

**Table S610:** Neuroticism → HDL cholesterol (2 SNPs, 0 at the stricter selection threshold)

| | | | | Exposure | | | | | | Outcome | | | | | | | |
|---|---|---|---|---|---|---|---|---|---|---|---|---|---|---|---|---|---|
| SNP | Chr | Position (bp) | EA/OA | $\hat{\gamma}_o$ | SE | $\hat{\gamma}_f$ | SE | $\hat{\gamma}_m$ | SE | $\hat{\beta}_o$ | SE | $\hat{\beta}_f$ | SE | $\hat{\beta}_m$ | SE | $F$ | Strict |
| rs7599666 | 2 | 13102084 | T/C | 0.085295 | 0.017185 | -0.098357 | 0.033921 | -0.063363 | 0.031421 | -0.032746 | 0.016234 | 0.008288 | 0.032740 | 0.054177 | 0.030599 | 24.635 | No |
| rs10488759 | 11 | 103491310 | C/T | -0.053870 | 0.011741 | 0.035891 | 0.023261 | 0.057983 | 0.021670 | -0.001110 | 0.011123 | -0.001599 | 0.022501 | 0.005183 | 0.021078 | 21.052 | No |

**Table S611:** Neuroticism → Height (2 SNPs, 0 at the stricter selection threshold)

| | | | | Exposure | | | | | | Outcome | | | | | | | |
|---|---|---|---|---|---|---|---|---|---|---|---|---|---|---|---|---|---|
| SNP | Chr | Position (bp) | EA/OA | $\hat{\gamma}_o$ | SE | $\hat{\gamma}_f$ | SE | $\hat{\gamma}_m$ | SE | $\hat{\beta}_o$ | SE | $\hat{\beta}_f$ | SE | $\hat{\beta}_m$ | SE | $F$ | Strict |
| rs7599666 | 2 | 13102084 | T/C | 0.085295 | 0.017185 | -0.098357 | 0.033921 | -0.063363 | 0.031421 | -0.004524 | 0.012829 | -0.005500 | 0.025205 | 0.009567 | 0.023452 | 24.635 | No |
| rs10488759 | 11 | 103491310 | C/T | -0.053870 | 0.011741 | 0.035891 | 0.023261 | 0.057983 | 0.021670 | -0.002258 | 0.008810 | 0.011283 | 0.017437 | 0.000428 | 0.016366 | 21.052 | No |

**Table S612:** Neuroticism → Hourly income (2 SNPs, 0 at the stricter selection threshold)

| | | | | Exposure | | | | | | Outcome | | | | | | | |
|---|---|---|---|---|---|---|---|---|---|---|---|---|---|---|---|---|---|
| SNP | Chr | Position (bp) | EA/OA | $\hat{\gamma}_o$ | SE | $\hat{\gamma}_f$ | SE | $\hat{\gamma}_m$ | SE | $\hat{\beta}_o$ | SE | $\hat{\beta}_f$ | SE | $\hat{\beta}_m$ | SE | $F$ | Strict |
| rs7599666 | 2 | 13102084 | T/C | 0.085295 | 0.017185 | -0.098357 | 0.033921 | -0.063363 | 0.031421 | -0.000202 | 0.018823 | -0.008541 | 0.034357 | 0.020259 | 0.031501 | 24.635 | No |
| rs10488759 | 11 | 103491310 | C/T | -0.053870 | 0.011741 | 0.035891 | 0.023261 | 0.057983 | 0.021670 | 0.006658 | 0.012740 | 0.007257 | 0.023655 | -0.019143 | 0.021843 | 21.052 | No |

**Table S613:** Neuroticism → Household income (2 SNPs, 0 at the stricter selection threshold)

| | | | | Exposure | | | | | | Outcome | | | | | | | |
|---|---|---|---|---|---|---|---|---|---|---|---|---|---|---|---|---|---|
| SNP | Chr | Position (bp) | EA/OA | $\hat{\gamma}_o$ | SE | $\hat{\gamma}_f$ | SE | $\hat{\gamma}_m$ | SE | $\hat{\beta}_o$ | SE | $\hat{\beta}_f$ | SE | $\hat{\beta}_m$ | SE | $F$ | Strict |
| rs7599666 | 2 | 13102084 | T/C | 0.085295 | 0.017185 | -0.098357 | 0.033921 | -0.063363 | 0.031421 | 0.004326 | 0.015282 | -0.029097 | 0.029972 | 0.026891 | 0.027710 | 24.635 | No |
| rs10488759 | 11 | 103491310 | C/T | -0.053870 | 0.011741 | 0.035891 | 0.023261 | 0.057983 | 0.021670 | 0.008888 | 0.010391 | -0.003197 | 0.020645 | -0.010258 | 0.019219 | 21.052 | No |

**Table S614:** Neuroticism → Migraine (2 SNPs, 0 at the stricter selection threshold)

| | | | | Exposure | | | | | | Outcome | | | | | | | |
|---|---|---|---|---|---|---|---|---|---|---|---|---|---|---|---|---|---|
| SNP | Chr | Position (bp) | EA/OA | $\hat{\gamma}_o$ | SE | $\hat{\gamma}_f$ | SE | $\hat{\gamma}_m$ | SE | $\hat{\beta}_o$ | SE | $\hat{\beta}_f$ | SE | $\hat{\beta}_m$ | SE | $F$ | Strict |
| rs7599666 | 2 | 13102084 | T/C | 0.085295 | 0.017185 | -0.098357 | 0.033921 | -0.063363 | 0.031421 | 0.003281 | 0.004953 | 0.001205 | 0.009895 | -0.009053 | 0.009174 | 24.635 | No |
| rs10488759 | 11 | 103491310 | C/T | -0.053870 | 0.011741 | 0.035891 | 0.023261 | 0.057983 | 0.021670 | 0.000769 | 0.003389 | -0.001141 | 0.006815 | -0.002083 | 0.006370 | 21.052 | No |

**Table S615:** Neuroticism → Morningness (2 SNPs, 0 at the stricter selection threshold)

| | | | | Exposure | | | | | | Outcome | | | | | | | |
|---|---|---|---|---|---|---|---|---|---|---|---|---|---|---|---|---|---|
| SNP | Chr | Position (bp) | EA/OA | $\hat{\gamma}_o$ | SE | $\hat{\gamma}_f$ | SE | $\hat{\gamma}_m$ | SE | $\hat{\beta}_o$ | SE | $\hat{\beta}_f$ | SE | $\hat{\beta}_m$ | SE | $F$ | Strict |
| rs7599666 | 2 | 13102084 | T/C | 0.085295 | 0.017185 | -0.098357 | 0.033921 | -0.063363 | 0.031421 | 0.022615 | 0.015594 | -0.056095 | 0.031102 | 0.000985 | 0.028826 | 24.635 | No |
| rs10488759 | 11 | 103491310 | C/T | -0.053870 | 0.011741 | 0.035891 | 0.023261 | 0.057983 | 0.021670 | 0.008692 | 0.010665 | 0.005021 | 0.021499 | -0.021783 | 0.020081 | 21.052 | No |

**Table S616:** Neuroticism → Myopia (2 SNPs, 0 at the stricter selection threshold)

| | | | | Exposure | | | | | | Outcome | | | | | | | |
|---|---|---|---|---|---|---|---|---|---|---|---|---|---|---|---|---|---|
| SNP | Chr | Position (bp) | EA/OA | $\hat{\gamma}_o$ | SE | $\hat{\gamma}_f$ | SE | $\hat{\gamma}_m$ | SE | $\hat{\beta}_o$ | SE | $\hat{\beta}_f$ | SE | $\hat{\beta}_m$ | SE | $F$ | Strict |
| rs7599666 | 2 | 13102084 | T/C | 0.085295 | 0.017185 | -0.098357 | 0.033921 | -0.063363 | 0.031421 | -0.004739 | 0.011637 | -0.008430 | 0.020465 | 0.010834 | 0.018857 | 24.635 | No |
| rs10488759 | 11 | 103491310 | C/T | -0.053870 | 0.011741 | 0.035891 | 0.023261 | 0.057983 | 0.021670 | 0.004208 | 0.007886 | -0.001946 | 0.014078 | -0.003890 | 0.013007 | 21.052 | No |

**Table S617:** Neuroticism → Non-HDL cholesterol (2 SNPs, 0 at the stricter selection threshold)

| | | | | Exposure | | | | | | Outcome | | | | | | | |
|---|---|---|---|---|---|---|---|---|---|---|---|---|---|---|---|---|---|
| SNP | Chr | Position (bp) | EA/OA | $\hat{\gamma}_o$ | SE | $\hat{\gamma}_f$ | SE | $\hat{\gamma}_m$ | SE | $\hat{\beta}_o$ | SE | $\hat{\beta}_f$ | SE | $\hat{\beta}_m$ | SE | $F$ | Strict |
| rs7599666 | 2 | 13102084 | T/C | 0.085295 | 0.017185 | -0.098357 | 0.033921 | -0.063363 | 0.031421 | -0.002795 | 0.015744 | -0.008606 | 0.031678 | 0.019001 | 0.029457 | 24.635 | No |
| rs10488759 | 11 | 103491310 | C/T | -0.053870 | 0.011741 | 0.035891 | 0.023261 | 0.057983 | 0.021670 | -0.028085 | 0.010779 | 0.026019 | 0.021812 | 0.025626 | 0.020428 | 21.052 | No |

**Table S618:** Neuroticism → Number of children (2 SNPs, 0 at the stricter selection threshold)

| | | | | Exposure | | | | | | Outcome | | | | | | | |
|---|---|---|---|---|---|---|---|---|---|---|---|---|---|---|---|---|---|
| SNP | Chr | Position (bp) | EA/OA | $\hat{\gamma}_o$ | SE | $\hat{\gamma}_f$ | SE | $\hat{\gamma}_m$ | SE | $\hat{\beta}_o$ | SE | $\hat{\beta}_f$ | SE | $\hat{\beta}_m$ | SE | $F$ | Strict |
| rs7599666 | 2 | 13102084 | T/C | 0.085295 | 0.017185 | -0.098357 | 0.033921 | -0.063363 | 0.031421 | -0.022304 | 0.015442 | -0.023601 | 0.030827 | 0.066680 | 0.028572 | 24.635 | No |
| rs10488759 | 11 | 103491310 | C/T | -0.053870 | 0.011741 | 0.035891 | 0.023261 | 0.057983 | 0.021670 | -0.008357 | 0.010561 | 0.014008 | 0.021318 | 0.005826 | 0.019914 | 21.052 | No |

**Table S619:** Neuroticism → Self-rated health (2 SNPs, 0 at the stricter selection threshold)

| | | | | Exposure | | | | | | Outcome | | | | | | | |
|---|---|---|---|---|---|---|---|---|---|---|---|---|---|---|---|---|---|
| SNP | Chr | Position (bp) | EA/OA | $\hat{\gamma}_o$ | SE | $\hat{\gamma}_f$ | SE | $\hat{\gamma}_m$ | SE | $\hat{\beta}_o$ | SE | $\hat{\beta}_f$ | SE | $\hat{\beta}_m$ | SE | $F$ | Strict |
| rs7599666 | 2 | 13102084 | T/C | 0.085295 | 0.017185 | -0.098357 | 0.033921 | -0.063363 | 0.031421 | -0.012713 | 0.015506 | -0.022028 | 0.030947 | 0.039932 | 0.028704 | 24.635 | No |
| rs10488759 | 11 | 103491310 | C/T | -0.053870 | 0.011741 | 0.035891 | 0.023261 | 0.057983 | 0.021670 | 0.011003 | 0.010613 | -0.018722 | 0.021370 | 0.001557 | 0.019963 | 21.052 | No |

**Table S620:** Neuroticism $\rightarrow$ Subjective well-being (2 SNPs, 0 at the stricter selection threshold)

| | | | | Exposure | | | | | | Outcome | | | | | | | |
|---|---|---|---|---|---|---|---|---|---|---|---|---|---|---|---|---|---|
| SNP | Chr | Position (bp) | EA/OA | $\hat{\gamma}_o$ | SE | $\hat{\gamma}_f$ | SE | $\hat{\gamma}_m$ | SE | $\hat{\beta}_o$ | SE | $\hat{\beta}_f$ | SE | $\hat{\beta}_m$ | SE | $F$ | Strict |
| rs7599666 | 2 | 13102084 | T/C | 0.085295 | 0.017185 | -0.098357 | 0.033921 | -0.063363 | 0.031421 | -0.047797 | 0.025063 | 0.009748 | 0.050376 | 0.075204 | 0.047359 | 24.635 | No |
| rs10488759 | 11 | 103491310 | C/T | -0.053870 | 0.011741 | 0.035891 | 0.023261 | 0.057983 | 0.021670 | -0.018291 | 0.017156 | 0.076527 | 0.034108 | -0.046738 | 0.032078 | 21.052 | No |

**Table S621:** Neuroticism $\rightarrow$ Systolic blood pressure (2 SNPs, 0 at the stricter selection threshold)

| | | | | Exposure | | | | | | Outcome | | | | | | | |
|---|---|---|---|---|---|---|---|---|---|---|---|---|---|---|---|---|---|
| SNP | Chr | Position (bp) | EA/OA | $\hat{\gamma}_o$ | SE | $\hat{\gamma}_f$ | SE | $\hat{\gamma}_m$ | SE | $\hat{\beta}_o$ | SE | $\hat{\beta}_f$ | SE | $\hat{\beta}_m$ | SE | $F$ | Strict |
| rs7599666 | 2 | 13102084 | T/C | 0.085295 | 0.017185 | -0.098357 | 0.033921 | -0.063363 | 0.031421 | 0.003521 | 0.015480 | 0.020650 | 0.031135 | -0.025325 | 0.028862 | 24.635 | No |
| rs10488759 | 11 | 103491310 | C/T | -0.053870 | 0.011741 | 0.035891 | 0.023261 | 0.057983 | 0.021670 | -0.001178 | 0.010601 | -0.034581 | 0.021501 | 0.028272 | 0.020120 | 21.052 | No |

### Non-HDL cholesterol

**Table S622:** Non-HDL cholesterol $\rightarrow$ Age at first birth (37 SNPs, 24 at the stricter selection threshold)

| | | | | Exposure | | | | | | Outcome | | | | | | | |
|---|---|---|---|---|---|---|---|---|---|---|---|---|---|---|---|---|---|
| SNP | Chr | Position (bp) | EA/OA | $\hat{\gamma}_o$ | SE | $\hat{\gamma}_f$ | SE | $\hat{\gamma}_m$ | SE | $\hat{\beta}_o$ | SE | $\hat{\beta}_f$ | SE | $\hat{\beta}_m$ | SE | $F$ | Strict |
| rs77054090 | 1 | 30757968 | A/G | -0.124099 | 0.026277 | 0.190887 | 0.052958 | 0.035355 | 0.048820 | 0.022664 | 0.040395 | -0.046164 | 0.084330 | -0.035939 | 0.077540 | 22.304 | No |
| rs11591147 | 1 | 55505647 | T/G | -0.534955 | 0.038307 | 0.091616 | 0.080604 | 0.000843 | 0.076843 | -0.009868 | 0.059065 | -0.026406 | 0.119532 | 0.071257 | 0.110649 | 195.020 | Yes |
| rs12740374 | 1 | 109817590 | T/G | -0.151554 | 0.012005 | -0.045952 | 0.024528 | 0.009833 | 0.023050 | -0.013153 | 0.018088 | 0.051458 | 0.039073 | -0.017111 | 0.036601 | 159.371 | Yes |
| rs557933 | 1 | 234853268 | C/A | 0.062241 | 0.010750 | -0.020164 | 0.021865 | -0.011960 | 0.019857 | -0.008013 | 0.016453 | 0.002130 | 0.034188 | 0.000819 | 0.030684 | 33.522 | Yes |
| rs693 | 2 | 21232195 | A/G | 0.107605 | 0.010096 | -0.001668 | 0.020458 | -0.000595 | 0.019091 | -0.006715 | 0.015170 | 0.019639 | 0.033184 | 0.004783 | 0.030978 | 113.597 | Yes |
| rs1260326 | 2 | 27730940 | C/T | -0.051151 | 0.010288 | -0.025181 | 0.020881 | 0.013902 | 0.019475 | 0.003670 | 0.015669 | 0.006855 | 0.033230 | -0.023950 | 0.030765 | 24.720 | No |
| rs41360247 | 2 | 44073656 | C/T | -0.118726 | 0.020727 | -0.065850 | 0.042640 | 0.031619 | 0.040045 | 0.029840 | 0.031432 | -0.057305 | 0.066909 | -0.020623 | 0.062570 | 32.811 | Yes |
| rs2430386 | 2 | 63178111 | T/C | 0.053393 | 0.010623 | -0.059297 | 0.021467 | -0.003979 | 0.019631 | 0.002483 | 0.016181 | -0.002926 | 0.033531 | 0.015474 | 0.030434 | 25.262 | No |
| rs1020526 | 4 | 66202712 | C/T | 0.051396 | 0.010676 | -0.046239 | 0.021244 | -0.045896 | 0.019444 | 0.023574 | 0.016296 | 0.017068 | 0.033665 | -0.070432 | 0.030809 | 23.176 | No |
| rs12916 | 5 | 74656539 | C/T | 0.086763 | 0.010336 | -0.008921 | 0.020842 | -0.000029 | 0.019493 | 0.016194 | 0.015702 | 0.008112 | 0.032778 | -0.029663 | 0.030594 | 70.463 | Yes |
| rs11134525 | 5 | 156480648 | T/A | 0.082328 | 0.011024 | -0.081562 | 0.022290 | 0.007726 | 0.020399 | 0.004427 | 0.016745 | -0.004731 | 0.035826 | -0.003056 | 0.032775 | 55.772 | Yes |
| rs2040748 | 6 | 31243785 | T/G | 0.073502 | 0.012859 | -0.009288 | 0.026129 | -0.071525 | 0.024088 | 0.010282 | 0.019473 | -0.044547 | 0.041226 | -0.001513 | 0.038238 | 32.673 | Yes |
| rs11753995 | 6 | 160575366 | A/G | 0.073938 | 0.013737 | -0.025252 | 0.027847 | -0.024202 | 0.025657 | 0.011841 | 0.020845 | -0.080409 | 0.044445 | 0.058108 | 0.040802 | 28.970 | No |
| rs74617384 | 6 | 160997118 | T/A | 0.136090 | 0.018381 | 0.015448 | 0.036804 | -0.025823 | 0.034342 | -0.021866 | 0.028079 | 0.018551 | 0.057596 | 0.031789 | 0.054362 | 54.817 | Yes |
| rs983309 | 8 | 9177732 | G/T | 0.071566 | 0.015571 | -0.019011 | 0.031384 | -0.031486 | 0.029483 | -0.026078 | 0.023410 | 0.041202 | 0.049436 | 0.022675 | 0.045871 | 21.124 | No |
| rs2081687 | 8 | 59388565 | C/T | -0.061182 | 0.010721 | 0.050694 | 0.021659 | -0.008044 | 0.020175 | 0.000181 | 0.016277 | -0.011904 | 0.034452 | 0.019957 | 0.031914 | 32.567 | Yes |
| rs6982502 | 8 | 126479362 | T/C | -0.082872 | 0.010056 | 0.052132 | 0.020560 | -0.039720 | 0.019211 | -0.010366 | 0.015065 | -0.046815 | 0.031867 | 0.071625 | 0.029585 | 67.915 | Yes |
| rs2254819 | 9 | 107666414 | C/T | -0.052062 | 0.010073 | 0.063226 | 0.020432 | -0.006976 | 0.018916 | -0.003074 | 0.015411 | 0.098577 | 0.032076 | -0.086889 | 0.029806 | 26.713 | No |
| rs635634 | 9 | 136155000 | T/C | 0.099374 | 0.013039 | -0.022427 | 0.026373 | -0.010540 | 0.024736 | 0.021492 | 0.019720 | -0.005636 | 0.041235 | -0.047024 | 0.038489 | 58.084 | Yes |

**Table S622:** Non-HDL cholesterol → Age at first birth (37 SNPs, 24 at the stricter selection threshold) (continued)

| | | | | Exposure | | | | | | Outcome | | | | | | | |
|---|---|---|---|---|---|---|---|---|---|---|---|---|---|---|---|---|---|
| SNP | Chr | Position (bp) | EA/OA | $\hat{\gamma}_o$ | SE | $\hat{\gamma}_f$ | SE | $\hat{\gamma}_m$ | SE | $\hat{\beta}_o$ | SE | $\hat{\beta}_f$ | SE | $\hat{\beta}_m$ | SE | $F$ | Strict |
| rs174535 | 11 | 61551356 | C/T | -0.048767 | 0.010563 | -0.018356 | 0.021287 | 0.031691 | 0.019802 | -0.010658 | 0.015963 | 0.033197 | 0.034210 | -0.013929 | 0.031833 | 21.315 | No |
| rs11604424 | 11 | 116651115 | T/C | -0.083335 | 0.012959 | 0.031092 | 0.026308 | -0.003560 | 0.024222 | -0.030155 | 0.019677 | 0.049907 | 0.042292 | 0.001582 | 0.038853 | 41.353 | Yes |
| rs73632737 | 11 | 126226775 | C/G | 0.092602 | 0.019340 | -0.010246 | 0.037957 | -0.028165 | 0.035560 | -0.013589 | 0.028976 | -0.003754 | 0.057669 | 0.062507 | 0.053387 | 22.926 | No |
| rs11158871 | 14 | 71091142 | T/C | -0.054319 | 0.011401 | 0.032524 | 0.023076 | 0.036829 | 0.020930 | -0.011016 | 0.017442 | 0.054914 | 0.036591 | -0.022504 | 0.033230 | 22.700 | No |
| rs2287997 | 16 | 72140553 | A/G | 0.092781 | 0.013321 | -0.033082 | 0.027182 | -0.013591 | 0.025449 | -0.037130 | 0.019964 | 0.017159 | 0.042728 | 0.033492 | 0.039764 | 48.511 | Yes |
| rs11079784 | 17 | 45702280 | C/T | -0.052492 | 0.010044 | 0.013564 | 0.020380 | 0.023454 | 0.019037 | 0.003089 | 0.015221 | 0.016066 | 0.032463 | -0.016447 | 0.030092 | 27.313 | No |
| rs77542162 | 17 | 67081278 | G/A | 0.188305 | 0.033340 | 0.001264 | 0.065288 | -0.027366 | 0.062250 | 0.050474 | 0.052485 | 0.064696 | 0.110509 | -0.193036 | 0.103011 | 31.900 | Yes |
| rs11668477 | 19 | 11195030 | G/A | -0.152014 | 0.012327 | -0.013635 | 0.024729 | 0.034372 | 0.023169 | 0.026656 | 0.018837 | -0.035416 | 0.039192 | -0.017736 | 0.036960 | 152.073 | Yes |
| rs2738447 | 19 | 11227480 | C/A | 0.063867 | 0.010708 | -0.008607 | 0.021704 | 0.006983 | 0.019826 | 0.013572 | 0.016171 | -0.020995 | 0.033665 | -0.016312 | 0.030652 | 35.574 | Yes |
| rs56255430 | 19 | 19477877 | C/A | -0.138186 | 0.018357 | 0.012213 | 0.037110 | 0.013793 | 0.034439 | -0.025917 | 0.027248 | -0.046520 | 0.057940 | 0.070121 | 0.052961 | 56.666 | Yes |
| rs2651106 | 19 | 35440959 | G/A | -0.055104 | 0.011513 | 0.068019 | 0.023351 | 0.038334 | 0.021359 | 0.028708 | 0.017448 | -0.057694 | 0.037223 | -0.002036 | 0.033591 | 22.908 | No |
| rs2965157 | 19 | 45176340 | C/T | -0.260131 | 0.029112 | -0.030956 | 0.058931 | -0.012280 | 0.054277 | 0.004509 | 0.043563 | -0.011166 | 0.093700 | 0.015091 | 0.085854 | 79.844 | Yes |
| rs2927437 | 19 | 45241638 | G/A | -0.059587 | 0.012764 | 0.029905 | 0.025359 | -0.041283 | 0.023677 | -0.013361 | 0.019231 | -0.008376 | 0.039283 | 0.027094 | 0.036625 | 21.794 | No |
| rs4803759 | 19 | 45327459 | C/T | 0.098003 | 0.011487 | 0.000575 | 0.023200 | -0.002352 | 0.021168 | -0.006803 | 0.017464 | 0.046281 | 0.036440 | -0.028031 | 0.033106 | 72.789 | Yes |
| rs394353 | 19 | 45367473 | G/A | 0.075982 | 0.010782 | -0.054851 | 0.021626 | -0.017648 | 0.019643 | -0.010653 | 0.016470 | -0.001025 | 0.033779 | 0.019473 | 0.030629 | 49.662 | Yes |
| rs429358 | 19 | 45411941 | C/T | 0.249871 | 0.013850 | 0.043345 | 0.028136 | -0.020927 | 0.026218 | 0.002002 | 0.021055 | 0.058375 | 0.044174 | -0.046966 | 0.041434 | 325.486 | Yes |
| rs7412 | 19 | 45412079 | T/C | -0.594515 | 0.018296 | -0.005659 | 0.037737 | -0.045700 | 0.034978 | 0.007476 | 0.027926 | 0.028038 | 0.059036 | -0.072576 | 0.055260 | 1055.877 | Yes |
| rs2207132 | 20 | 39142516 | A/G | 0.190220 | 0.027171 | -0.131188 | 0.053917 | 0.040206 | 0.051595 | -0.045215 | 0.041398 | 0.032573 | 0.084632 | 0.083373 | 0.080124 | 49.012 | Yes |

**Table S623:** Non-HDL cholesterol $\rightarrow$ Age at menarche (37 SNPs, 24 at the stricter selection threshold)

| | | | | Exposure | | | | | | Outcome | | | | | | | |
|---|---|---|---|---|---|---|---|---|---|---|---|---|---|---|---|---|---|
| SNP | Chr | Position (bp) | EA/OA | $\hat{\gamma}_o$ | SE | $\hat{\gamma}_f$ | SE | $\hat{\gamma}_m$ | SE | $\hat{\beta}_o$ | SE | $\hat{\beta}_f$ | SE | $\hat{\beta}_m$ | SE | $F$ | Strict |
| rs77054090 | 1 | 30757968 | A/G | -0.124099 | 0.026277 | 0.190887 | 0.052958 | 0.035355 | 0.048820 | -0.068677 | 0.034479 | 0.068405 | 0.069182 | 0.075793 | 0.063174 | 22.304 | No |
| rs11591147 | 1 | 55505647 | T/G | -0.534955 | 0.038307 | 0.091616 | 0.080604 | 0.000843 | 0.076843 | -0.080284 | 0.050391 | 0.156222 | 0.098517 | 0.000697 | 0.096100 | 195.020 | Yes |
| rs12740374 | 1 | 109817590 | T/G | -0.151554 | 0.012005 | -0.045952 | 0.024528 | 0.009833 | 0.023050 | -0.008189 | 0.015524 | 0.028676 | 0.031528 | -0.018947 | 0.029568 | 159.371 | Yes |
| rs557933 | 1 | 234853268 | C/A | 0.062241 | 0.010750 | -0.020164 | 0.021865 | -0.011960 | 0.019857 | -0.014439 | 0.014075 | 0.021496 | 0.028047 | -0.001577 | 0.025055 | 33.522 | Yes |
| rs693 | 2 | 21232195 | A/G | 0.107605 | 0.010096 | -0.001668 | 0.020458 | -0.000595 | 0.019091 | 0.007040 | 0.013036 | -0.028156 | 0.026529 | 0.015562 | 0.024642 | 113.597 | Yes |
| rs1260326 | 2 | 27730940 | C/T | -0.051151 | 0.010288 | -0.025181 | 0.020881 | 0.013902 | 0.019475 | -0.016675 | 0.013389 | 0.030616 | 0.026921 | -0.005709 | 0.024820 | 24.720 | No |
| rs41360247 | 2 | 44073656 | C/T | -0.118726 | 0.020727 | -0.065850 | 0.042640 | 0.031619 | 0.040045 | -0.033879 | 0.026895 | 0.034510 | 0.054852 | 0.032279 | 0.050454 | 32.811 | Yes |
| rs2430386 | 2 | 63178111 | T/C | 0.053393 | 0.010623 | -0.059297 | 0.021467 | -0.003979 | 0.019631 | 0.019928 | 0.013902 | -0.005554 | 0.027656 | -0.027342 | 0.024911 | 25.262 | No |
| rs1020526 | 4 | 66202712 | C/T | 0.051396 | 0.010676 | -0.046239 | 0.021244 | -0.045896 | 0.019444 | 0.001274 | 0.013982 | 0.028535 | 0.027085 | -0.030122 | 0.024631 | 23.176 | No |
| rs12916 | 5 | 74656539 | C/T | 0.086763 | 0.010336 | -0.008921 | 0.020842 | -0.000029 | 0.019493 | 0.004725 | 0.013536 | -0.050108 | 0.027122 | 0.051400 | 0.025031 | 70.463 | Yes |
| rs11134525 | 5 | 156480648 | T/A | 0.082328 | 0.011024 | -0.081562 | 0.022290 | 0.007726 | 0.020399 | 0.009812 | 0.014328 | -0.010505 | 0.029025 | -0.021678 | 0.026340 | 55.772 | Yes |
| rs2040748 | 6 | 31243785 | T/G | 0.073502 | 0.012859 | -0.009288 | 0.026129 | -0.071525 | 0.024088 | -0.072398 | 0.016776 | 0.101996 | 0.033666 | 0.025896 | 0.030723 | 32.673 | Yes |
| rs11753995 | 6 | 160575366 | A/G | 0.073938 | 0.013737 | -0.025252 | 0.027847 | -0.024202 | 0.025657 | -0.026263 | 0.017840 | 0.016569 | 0.036191 | 0.026163 | 0.033234 | 28.970 | No |
| rs74617384 | 6 | 160997118 | T/A | 0.136090 | 0.018381 | 0.015448 | 0.036804 | -0.025823 | 0.034342 | 0.001214 | 0.024019 | -0.026426 | 0.047739 | 0.017071 | 0.044227 | 54.817 | Yes |
| rs983309 | 8 | 9177732 | G/T | 0.071566 | 0.015571 | -0.019011 | 0.031384 | -0.031486 | 0.029483 | -0.014197 | 0.020200 | 0.041233 | 0.040528 | -0.017460 | 0.037560 | 21.124 | No |
| rs2081687 | 8 | 59388565 | C/T | -0.061182 | 0.010721 | 0.050694 | 0.021659 | -0.008044 | 0.020175 | 0.011392 | 0.014013 | 0.013348 | 0.027778 | -0.029058 | 0.025652 | 32.567 | Yes |
| rs6982502 | 8 | 126479362 | T/C | -0.082872 | 0.010056 | 0.052132 | 0.020560 | -0.039720 | 0.019211 | 0.013727 | 0.013018 | -0.019392 | 0.026052 | -0.010017 | 0.024091 | 67.915 | Yes |
| rs2254819 | 9 | 107666414 | C/T | -0.052062 | 0.010073 | 0.063226 | 0.020432 | -0.006976 | 0.018916 | 0.009315 | 0.013122 | -0.017402 | 0.026031 | -0.003669 | 0.023936 | 26.713 | No |
| rs635634 | 9 | 136155000 | T/C | 0.099374 | 0.013039 | -0.022427 | 0.026373 | -0.010540 | 0.024736 | 0.009755 | 0.017007 | 0.014198 | 0.033888 | -0.011289 | 0.031526 | 58.084 | Yes |

**Table S623:** Non-HDL cholesterol $\rightarrow$ Age at menarche (37 SNPs, 24 at the stricter selection threshold) (continued)

| | | | | Exposure | | | | | | Outcome | | | | | | | |
|---|---|---|---|---|---|---|---|---|---|---|---|---|---|---|---|---|---|
| SNP | Chr | Position (bp) | EA/OA | $\hat{\gamma}_o$ | SE | $\hat{\gamma}_f$ | SE | $\hat{\gamma}_m$ | SE | $\hat{\beta}_o$ | SE | $\hat{\beta}_f$ | SE | $\hat{\beta}_m$ | SE | $F$ | Strict |
| rs174535 | 11 | 61551356 | C/T | -0.048767 | 0.010563 | -0.018356 | 0.021287 | 0.031691 | 0.019802 | 0.008970 | 0.013703 | -0.000766 | 0.027752 | -0.014849 | 0.025593 | 21.315 | No |
| rs11604424 | 11 | 116651115 | T/C | -0.083335 | 0.012959 | 0.031092 | 0.026308 | -0.003560 | 0.024222 | -0.005023 | 0.016901 | -0.016561 | 0.034130 | 0.031655 | 0.031075 | 41.353 | Yes |
| rs73632737 | 11 | 126226775 | C/G | 0.092602 | 0.019340 | -0.010246 | 0.037957 | -0.028165 | 0.035560 | -0.013256 | 0.025110 | 0.076783 | 0.048283 | -0.054500 | 0.044489 | 22.926 | No |
| rs11158871 | 14 | 71091142 | T/C | -0.054319 | 0.011401 | 0.032524 | 0.023076 | 0.036829 | 0.020930 | 0.016240 | 0.014920 | -0.047579 | 0.029460 | 0.014864 | 0.026389 | 22.700 | No |
| rs2287997 | 16 | 72140553 | A/G | 0.092781 | 0.013321 | -0.033082 | 0.027182 | -0.013591 | 0.025449 | 0.032212 | 0.017304 | 0.006404 | 0.034896 | -0.057968 | 0.032235 | 48.511 | Yes |
| rs11079784 | 17 | 45702280 | C/T | -0.052492 | 0.010044 | 0.013564 | 0.020380 | 0.023454 | 0.019037 | 0.010161 | 0.013028 | 0.013884 | 0.026289 | -0.007594 | 0.024311 | 27.313 | No |
| rs77542162 | 17 | 67081278 | G/A | 0.188305 | 0.033340 | 0.001264 | 0.065288 | -0.027366 | 0.062250 | -0.041129 | 0.043358 | -0.054069 | 0.084404 | 0.126656 | 0.081080 | 31.900 | Yes |
| rs11668477 | 19 | 11195030 | G/A | -0.152014 | 0.012327 | -0.013635 | 0.024729 | 0.034372 | 0.023169 | 0.016380 | 0.016036 | -0.009923 | 0.031844 | -0.018801 | 0.029900 | 152.073 | Yes |
| rs2738447 | 19 | 11227480 | C/A | 0.063867 | 0.010708 | -0.008607 | 0.021704 | 0.006983 | 0.019826 | -0.017795 | 0.013904 | 0.043422 | 0.027809 | -0.006179 | 0.025220 | 35.574 | Yes |
| rs56255430 | 19 | 19477877 | C/A | -0.138186 | 0.018357 | 0.012213 | 0.037110 | 0.013793 | 0.034439 | -0.019469 | 0.023911 | -0.018682 | 0.047941 | 0.055775 | 0.044083 | 56.666 | Yes |
| rs2651106 | 19 | 35440959 | G/A | -0.055104 | 0.011513 | 0.068019 | 0.023351 | 0.038334 | 0.021359 | -0.000748 | 0.014923 | -0.015520 | 0.030081 | 0.019886 | 0.027064 | 22.908 | No |
| rs2965157 | 19 | 45176340 | C/T | -0.260131 | 0.029112 | -0.030956 | 0.058931 | -0.012280 | 0.054277 | -0.016533 | 0.037862 | 0.133297 | 0.076224 | -0.107860 | 0.069098 | 79.844 | Yes |
| rs2927437 | 19 | 45241638 | G/A | -0.059587 | 0.012764 | 0.029905 | 0.025359 | -0.041283 | 0.023677 | 0.022642 | 0.016559 | 0.001874 | 0.032540 | -0.032600 | 0.030153 | 21.794 | No |
| rs4803759 | 19 | 45327459 | C/T | 0.098003 | 0.011487 | 0.000575 | 0.023200 | -0.002352 | 0.021168 | 0.024399 | 0.015000 | 0.019600 | 0.029709 | -0.065112 | 0.026776 | 72.789 | Yes |
| rs394353 | 19 | 45367473 | G/A | 0.075982 | 0.010782 | -0.054851 | 0.021626 | -0.017648 | 0.019643 | 0.028105 | 0.014087 | -0.072166 | 0.027710 | 0.018744 | 0.024946 | 49.662 | Yes |
| rs429358 | 19 | 45411941 | C/T | 0.249871 | 0.013850 | 0.043345 | 0.028136 | -0.020927 | 0.026218 | 0.011891 | 0.017981 | -0.037896 | 0.035970 | -0.012489 | 0.033244 | 325.486 | Yes |
| rs7412 | 19 | 45412079 | T/C | -0.594515 | 0.018296 | -0.005659 | 0.037737 | -0.045700 | 0.034978 | -0.005778 | 0.023916 | 0.027818 | 0.048702 | -0.021177 | 0.045224 | 1055.877 | Yes |
| rs2207132 | 20 | 39142516 | A/G | 0.190220 | 0.027171 | -0.131188 | 0.053917 | 0.040206 | 0.051595 | 0.026781 | 0.035268 | -0.091792 | 0.070322 | 0.050453 | 0.066623 | 49.012 | Yes |

**Table S624:** Non-HDL cholesterol $\rightarrow$ Asthma (37 SNPs, 24 at the stricter selection threshold)

| | | | | Exposure | | | | | | Outcome | | | | | | | |
|---|---|---|---|---|---|---|---|---|---|---|---|---|---|---|---|---|---|
| SNP | Chr | Position (bp) | EA/OA | $\hat{\gamma}_o$ | SE | $\hat{\gamma}_f$ | SE | $\hat{\gamma}_m$ | SE | $\hat{\beta}_o$ | SE | $\hat{\beta}_f$ | SE | $\hat{\beta}_m$ | SE | $F$ | Strict |
| rs77054090 | 1 | 30757968 | A/G | -0.124099 | 0.026277 | 0.190887 | 0.052958 | 0.035355 | 0.048820 | 0.000648 | 0.009636 | 0.033249 | 0.019355 | -0.033465 | 0.017836 | 22.304 | No |
| rs11591147 | 1 | 55505647 | T/G | -0.534955 | 0.038307 | 0.091616 | 0.080604 | 0.000843 | 0.076843 | -0.006728 | 0.014037 | -0.003358 | 0.029322 | 0.029250 | 0.027865 | 195.020 | Yes |
| rs12740374 | 1 | 109817590 | T/G | -0.151554 | 0.012005 | -0.045952 | 0.024528 | 0.009833 | 0.023050 | 0.001578 | 0.004407 | -0.013175 | 0.008934 | 0.011694 | 0.008395 | 159.371 | Yes |
| rs557933 | 1 | 234853268 | C/A | 0.062241 | 0.010750 | -0.020164 | 0.021865 | -0.011960 | 0.019857 | -0.002515 | 0.003970 | 0.009586 | 0.007965 | -0.003060 | 0.007204 | 33.522 | Yes |
| rs693 | 2 | 21232195 | A/G | 0.107605 | 0.010096 | -0.001668 | 0.020458 | -0.000595 | 0.019091 | 0.000604 | 0.003696 | -0.001589 | 0.007447 | -0.002622 | 0.006933 | 113.597 | Yes |
| rs1260326 | 2 | 27730940 | C/T | -0.051151 | 0.010288 | -0.025181 | 0.020881 | 0.013902 | 0.019475 | 0.001554 | 0.003775 | -0.000505 | 0.007596 | -0.003380 | 0.007055 | 24.720 | No |
| rs41360247 | 2 | 44073656 | C/T | -0.118726 | 0.020727 | -0.065850 | 0.042640 | 0.031619 | 0.040045 | -0.005880 | 0.007574 | 0.008957 | 0.015554 | 0.004211 | 0.014481 | 32.811 | Yes |
| rs2430386 | 2 | 63178111 | T/C | 0.053393 | 0.010623 | -0.059297 | 0.021467 | -0.003979 | 0.019631 | 0.002507 | 0.003920 | -0.005240 | 0.007853 | 0.006100 | 0.007163 | 25.262 | No |
| rs1020526 | 4 | 66202712 | C/T | 0.051396 | 0.010676 | -0.046239 | 0.021244 | -0.045896 | 0.019444 | -0.002456 | 0.003941 | -0.002281 | 0.007748 | 0.003980 | 0.007070 | 23.176 | No |
| rs12916 | 5 | 74656539 | C/T | 0.086763 | 0.010336 | -0.008921 | 0.020842 | -0.000029 | 0.019493 | 0.000151 | 0.003790 | 0.004054 | 0.007596 | -0.008037 | 0.007090 | 70.463 | Yes |
| rs11134525 | 5 | 156480648 | T/A | 0.082328 | 0.011024 | -0.081562 | 0.022290 | 0.007726 | 0.020399 | 0.001872 | 0.004064 | 0.009594 | 0.008127 | -0.010897 | 0.007416 | 55.772 | Yes |
| rs2040748 | 6 | 31243785 | T/G | 0.073502 | 0.012859 | -0.009288 | 0.026129 | -0.071525 | 0.024088 | -0.008390 | 0.004738 | -0.005849 | 0.009533 | 0.004720 | 0.008770 | 32.673 | Yes |
| rs11753995 | 6 | 160575366 | A/G | 0.073938 | 0.013737 | -0.025252 | 0.027847 | -0.024202 | 0.025657 | -0.001193 | 0.005048 | -0.000755 | 0.010158 | 0.004893 | 0.009324 | 28.970 | No |
| rs74617384 | 6 | 160997118 | T/A | 0.136090 | 0.018381 | 0.015448 | 0.036804 | -0.025823 | 0.034342 | 0.002406 | 0.006745 | 0.012978 | 0.013426 | -0.016013 | 0.012487 | 54.817 | Yes |
| rs983309 | 8 | 9177732 | G/T | 0.071566 | 0.015571 | -0.019011 | 0.031384 | -0.031486 | 0.029483 | 0.010973 | 0.005688 | 0.002555 | 0.011424 | -0.032997 | 0.010711 | 21.124 | No |
| rs2081687 | 8 | 59388565 | C/T | -0.061182 | 0.010721 | 0.050694 | 0.021659 | -0.008044 | 0.020175 | 0.002423 | 0.003926 | -0.008892 | 0.007895 | 0.003593 | 0.007353 | 32.567 | Yes |
| rs6982502 | 8 | 126479362 | T/C | -0.082872 | 0.010056 | 0.052132 | 0.020560 | -0.039720 | 0.019211 | 0.004570 | 0.003684 | -0.014232 | 0.007462 | 0.004804 | 0.006958 | 67.915 | Yes |
| rs2254819 | 9 | 107666414 | C/T | -0.052062 | 0.010073 | 0.063226 | 0.020432 | -0.006976 | 0.018916 | 0.001501 | 0.003691 | 0.001556 | 0.007435 | -0.004680 | 0.006880 | 26.713 | No |
| rs635634 | 9 | 136155000 | T/C | 0.099374 | 0.013039 | -0.022427 | 0.026373 | -0.010540 | 0.024736 | 0.003356 | 0.004774 | 0.001978 | 0.009592 | -0.003006 | 0.008994 | 58.084 | Yes |

**Table S624:** Non-HDL cholesterol $\rightarrow$ Asthma (37 SNPs, 24 at the stricter selection threshold) (continued)

| | | | | Exposure | | | | | | Outcome | | | | | | | |
|---|---|---|---|---|---|---|---|---|---|---|---|---|---|---|---|---|---|
| SNP | Chr | Position (bp) | EA/OA | $\hat{\gamma}_o$ | SE | $\hat{\gamma}_f$ | SE | $\hat{\gamma}_m$ | SE | $\hat{\beta}_o$ | SE | $\hat{\beta}_f$ | SE | $\hat{\beta}_m$ | SE | $F$ | Strict |
| rs174535 | 11 | 61551356 | C/T | -0.048767 | 0.010563 | -0.018356 | 0.021287 | 0.031691 | 0.019802 | -0.006936 | 0.003871 | 0.008457 | 0.007759 | -0.005034 | 0.007200 | 21.315 | No |
| rs11604424 | 11 | 116651115 | T/C | -0.083335 | 0.012959 | 0.031092 | 0.026308 | -0.003560 | 0.024222 | 0.003044 | 0.004765 | 0.000776 | 0.009637 | -0.006497 | 0.008843 | 41.353 | Yes |
| rs73632737 | 11 | 126226775 | C/G | 0.092602 | 0.019340 | -0.010246 | 0.037957 | -0.028165 | 0.035560 | -0.014276 | 0.007082 | -0.000582 | 0.013866 | 0.029500 | 0.012943 | 22.926 | No |
| rs11158871 | 14 | 71091142 | T/C | -0.054319 | 0.011401 | 0.032524 | 0.023076 | 0.036829 | 0.020930 | 0.007039 | 0.004202 | -0.015434 | 0.008415 | -0.003734 | 0.007614 | 22.700 | No |
| rs2287997 | 16 | 72140553 | A/G | 0.092781 | 0.013321 | -0.033082 | 0.027182 | -0.013591 | 0.025449 | 0.006598 | 0.004891 | -0.006126 | 0.009880 | -0.003064 | 0.009212 | 48.511 | Yes |
| rs11079784 | 17 | 45702280 | C/T | -0.052492 | 0.010044 | 0.013564 | 0.020380 | 0.023454 | 0.019037 | 0.001476 | 0.003674 | -0.000207 | 0.007398 | -0.002825 | 0.006903 | 27.313 | No |
| rs77542162 | 17 | 67081278 | G/A | 0.188305 | 0.033340 | 0.001264 | 0.065288 | -0.027366 | 0.062250 | -0.017615 | 0.012046 | -0.018735 | 0.023698 | 0.050741 | 0.022599 | 31.900 | Yes |
| rs11668477 | 19 | 11195030 | G/A | -0.152014 | 0.012327 | -0.013635 | 0.024729 | 0.034372 | 0.023169 | 0.009111 | 0.004517 | -0.009420 | 0.009026 | -0.005845 | 0.008452 | 152.073 | Yes |
| rs2738447 | 19 | 11227480 | C/A | 0.063867 | 0.010708 | -0.008607 | 0.021704 | 0.006983 | 0.019826 | -0.004807 | 0.003953 | 0.004265 | 0.007920 | 0.005240 | 0.007214 | 35.574 | Yes |
| rs56255430 | 19 | 19477877 | C/A | -0.138186 | 0.018357 | 0.012213 | 0.037110 | 0.013793 | 0.034439 | 0.002444 | 0.006727 | -0.008201 | 0.013587 | 0.000134 | 0.012596 | 56.666 | Yes |
| rs2651106 | 19 | 35440959 | G/A | -0.055104 | 0.011513 | 0.068019 | 0.023351 | 0.038334 | 0.021359 | -0.003603 | 0.004243 | 0.014157 | 0.008511 | -0.009353 | 0.007741 | 22.908 | No |
| rs2965157 | 19 | 45176340 | C/T | -0.260131 | 0.029112 | -0.030956 | 0.058931 | -0.012280 | 0.054277 | -0.006709 | 0.010678 | -0.011737 | 0.021672 | 0.027710 | 0.019853 | 79.844 | Yes |
| rs2927437 | 19 | 45241638 | G/A | -0.059587 | 0.012764 | 0.029905 | 0.025359 | -0.041283 | 0.023677 | 0.008372 | 0.004678 | -0.008188 | 0.009270 | -0.006278 | 0.008654 | 21.794 | No |
| rs4803759 | 19 | 45327459 | C/T | 0.098003 | 0.011487 | 0.000575 | 0.023200 | -0.002352 | 0.021168 | -0.006594 | 0.004230 | 0.008599 | 0.008474 | 0.006329 | 0.007707 | 72.789 | Yes |
| rs394353 | 19 | 45367473 | G/A | 0.075982 | 0.010782 | -0.054851 | 0.021626 | -0.017648 | 0.019643 | 0.004449 | 0.003981 | -0.005916 | 0.007892 | 0.001415 | 0.007146 | 49.662 | Yes |
| rs429358 | 19 | 45411941 | C/T | 0.249871 | 0.013850 | 0.043345 | 0.028136 | -0.020927 | 0.026218 | -0.007578 | 0.005082 | 0.003581 | 0.010285 | 0.003210 | 0.009568 | 325.486 | Yes |
| rs7412 | 19 | 45412079 | T/C | -0.594515 | 0.018296 | -0.005659 | 0.037737 | -0.045700 | 0.034978 | 0.000885 | 0.006706 | 0.006185 | 0.013710 | -0.007557 | 0.012735 | 1055.877 | Yes |
| rs2207132 | 20 | 39142516 | A/G | 0.190220 | 0.027171 | -0.131188 | 0.053917 | 0.040206 | 0.051595 | 0.020839 | 0.009955 | -0.013691 | 0.019595 | -0.028667 | 0.018830 | 49.012 | Yes |

**Table S625:** Non-HDL cholesterol → BMI (37 SNPs, 24 at the stricter selection threshold)

| | | | | Exposure | | | | | | Outcome | | | | | | | |
|---|---|---|---|---|---|---|---|---|---|---|---|---|---|---|---|---|---|
| SNP | Chr | Position (bp) | EA/OA | $\hat{\gamma}_o$ | SE | $\hat{\gamma}_f$ | SE | $\hat{\gamma}_m$ | SE | $\hat{\beta}_o$ | SE | $\hat{\beta}_f$ | SE | $\hat{\beta}_m$ | SE | $F$ | Strict |
| rs77054090 | 1 | 30757968 | A/G | -0.124099 | 0.026277 | 0.190887 | 0.052958 | 0.035355 | 0.048820 | -0.033988 | 0.025023 | 0.029855 | 0.050539 | 0.021132 | 0.046663 | 22.304 | No |
| rs11591147 | 1 | 55505647 | T/G | -0.534955 | 0.038307 | 0.091616 | 0.080604 | 0.000843 | 0.076843 | 0.060510 | 0.036574 | -0.061432 | 0.076609 | -0.052139 | 0.072970 | 195.020 | Yes |
| rs12740374 | 1 | 109817590 | T/G | -0.151554 | 0.012005 | -0.045952 | 0.024528 | 0.009833 | 0.023050 | 0.009330 | 0.011462 | -0.039075 | 0.023359 | 0.023875 | 0.021959 | 159.371 | Yes |
| rs557933 | 1 | 234853268 | C/A | 0.062241 | 0.010750 | -0.020164 | 0.021865 | -0.011960 | 0.019857 | -0.001722 | 0.010203 | 0.003670 | 0.020732 | -0.001779 | 0.018802 | 33.522 | Yes |
| rs693 | 2 | 21232195 | A/G | 0.107605 | 0.010096 | -0.001668 | 0.020458 | -0.000595 | 0.019091 | -0.004210 | 0.009601 | -0.025425 | 0.019488 | 0.028520 | 0.018166 | 113.597 | Yes |
| rs1260326 | 2 | 27730940 | C/T | -0.051151 | 0.010288 | -0.025181 | 0.020881 | 0.013902 | 0.019475 | 0.013853 | 0.009802 | -0.026245 | 0.019858 | 0.023064 | 0.018470 | 24.720 | No |
| rs41360247 | 2 | 44073656 | C/T | -0.118726 | 0.020727 | -0.065850 | 0.042640 | 0.031619 | 0.040045 | 0.009537 | 0.019685 | -0.000679 | 0.040636 | -0.029973 | 0.037886 | 32.811 | Yes |
| rs2430386 | 2 | 63178111 | T/C | 0.053393 | 0.010623 | -0.059297 | 0.021467 | -0.003979 | 0.019631 | 0.011945 | 0.010079 | 0.005975 | 0.020442 | -0.017653 | 0.018697 | 25.262 | No |
| rs1020526 | 4 | 66202712 | C/T | 0.051396 | 0.010676 | -0.046239 | 0.021244 | -0.045896 | 0.019444 | -0.004363 | 0.010136 | 0.019512 | 0.020190 | -0.007547 | 0.018478 | 23.176 | No |
| rs12916 | 5 | 74656539 | C/T | 0.086763 | 0.010336 | -0.008921 | 0.020842 | -0.000029 | 0.019493 | -0.033822 | 0.009839 | 0.016392 | 0.019837 | 0.011482 | 0.018543 | 70.463 | Yes |
| rs11134525 | 5 | 156480648 | T/A | 0.082328 | 0.011024 | -0.081562 | 0.022290 | 0.007726 | 0.020399 | 0.016751 | 0.010456 | -0.037793 | 0.021155 | 0.006968 | 0.019349 | 55.772 | Yes |
| rs2040748 | 6 | 31243785 | T/G | 0.073502 | 0.012859 | -0.009288 | 0.026129 | -0.071525 | 0.024088 | 0.001332 | 0.012219 | -0.003996 | 0.024861 | 0.013065 | 0.022933 | 32.673 | Yes |
| rs11753995 | 6 | 160575366 | A/G | 0.073938 | 0.013737 | -0.025252 | 0.027847 | -0.024202 | 0.025657 | -0.006746 | 0.013048 | -0.036486 | 0.026493 | 0.056031 | 0.024390 | 28.970 | No |
| rs74617384 | 6 | 160997118 | T/A | 0.136090 | 0.018381 | 0.015448 | 0.036804 | -0.025823 | 0.034342 | -0.006466 | 0.017488 | 0.032212 | 0.035144 | -0.016130 | 0.032732 | 54.817 | Yes |
| rs983309 | 8 | 9177732 | G/T | 0.071566 | 0.015571 | -0.019011 | 0.031384 | -0.031486 | 0.029483 | 0.032618 | 0.014785 | 0.038369 | 0.029834 | -0.109947 | 0.028018 | 21.124 | No |
| rs2081687 | 8 | 59388565 | C/T | -0.061182 | 0.010721 | 0.050694 | 0.021659 | -0.008044 | 0.020175 | 0.002894 | 0.010194 | -0.010149 | 0.020624 | -0.004393 | 0.019227 | 32.567 | Yes |
| rs6982502 | 8 | 126479362 | T/C | -0.082872 | 0.010056 | 0.052132 | 0.020560 | -0.039720 | 0.019211 | 0.018929 | 0.009557 | -0.011218 | 0.019504 | -0.004269 | 0.018220 | 67.915 | Yes |
| rs2254819 | 9 | 107666414 | C/T | -0.052062 | 0.010073 | 0.063226 | 0.020432 | -0.006976 | 0.018916 | -0.013121 | 0.009579 | 0.023171 | 0.019435 | 0.005953 | 0.018013 | 26.713 | No |
| rs635634 | 9 | 136155000 | T/C | 0.099374 | 0.013039 | -0.022427 | 0.026373 | -0.010540 | 0.024736 | 0.010741 | 0.012405 | -0.021141 | 0.025048 | 0.016141 | 0.023524 | 58.084 | Yes |

**Table S625:** Non-HDL cholesterol → BMI (37 SNPs, 24 at the stricter selection threshold) (continued)

| | | | | Exposure | | | | | | Outcome | | | | | | | |
|---|---|---|---|---|---|---|---|---|---|---|---|---|---|---|---|---|---|
| SNP | Chr | Position (bp) | EA/OA | $\hat{\gamma}_o$ | SE | $\hat{\gamma}_f$ | SE | $\hat{\gamma}_m$ | SE | $\hat{\beta}_o$ | SE | $\hat{\beta}_f$ | SE | $\hat{\beta}_m$ | SE | $F$ | Strict |
| rs174535 | 11 | 61551356 | C/T | -0.048767 | 0.010563 | -0.018356 | 0.021287 | 0.031691 | 0.019802 | -0.000449 | 0.010072 | 0.005189 | 0.020294 | 0.004197 | 0.018856 | 21.315 | No |
| rs11604424 | 11 | 116651115 | T/C | -0.083335 | 0.012959 | 0.031092 | 0.026308 | -0.003560 | 0.024222 | -0.012342 | 0.012308 | 0.022977 | 0.025166 | 0.008936 | 0.023133 | 41.353 | Yes |
| rs73632737 | 11 | 126226775 | C/G | 0.092602 | 0.019340 | -0.010246 | 0.037957 | -0.028165 | 0.035560 | 0.012799 | 0.018395 | -0.006851 | 0.036114 | -0.012362 | 0.033826 | 22.926 | No |
| rs11158871 | 14 | 71091142 | T/C | -0.054319 | 0.011401 | 0.032524 | 0.023076 | 0.036829 | 0.020930 | -0.007411 | 0.010821 | 0.010731 | 0.021934 | 0.004965 | 0.019892 | 22.700 | No |
| rs2287997 | 16 | 72140553 | A/G | 0.092781 | 0.013321 | -0.033082 | 0.027182 | -0.013591 | 0.025449 | 0.006587 | 0.012648 | -0.015744 | 0.025802 | 0.023506 | 0.024106 | 48.511 | Yes |
| rs11079784 | 17 | 45702280 | C/T | -0.052492 | 0.010044 | 0.013564 | 0.020380 | 0.023454 | 0.019037 | -0.017132 | 0.009538 | 0.019632 | 0.019342 | 0.020016 | 0.018083 | 27.313 | No |
| rs77542162 | 17 | 67081278 | G/A | 0.188305 | 0.033340 | 0.001264 | 0.065288 | -0.027366 | 0.062250 | 0.044011 | 0.031349 | -0.058126 | 0.061903 | -0.049349 | 0.059176 | 31.900 | Yes |
| rs11668477 | 19 | 11195030 | G/A | -0.152014 | 0.012327 | -0.013635 | 0.024729 | 0.034372 | 0.023169 | 0.005410 | 0.011729 | -0.010107 | 0.023619 | 0.005171 | 0.022142 | 152.073 | Yes |
| rs2738447 | 19 | 11227480 | C/A | 0.063867 | 0.010708 | -0.008607 | 0.021704 | 0.006983 | 0.019826 | -0.006854 | 0.010171 | 0.007980 | 0.020615 | 0.011860 | 0.018837 | 35.574 | Yes |
| rs56255430 | 19 | 19477877 | C/A | -0.138186 | 0.018357 | 0.012213 | 0.037110 | 0.013793 | 0.034439 | -0.000195 | 0.017421 | -0.018509 | 0.035497 | 0.011464 | 0.032982 | 56.666 | Yes |
| rs2651106 | 19 | 35440959 | G/A | -0.055104 | 0.011513 | 0.068019 | 0.023351 | 0.038334 | 0.021359 | 0.001382 | 0.010919 | -0.000980 | 0.022202 | -0.007908 | 0.020251 | 22.908 | No |
| rs2965157 | 19 | 45176340 | C/T | -0.260131 | 0.029112 | -0.030956 | 0.058931 | -0.012280 | 0.054277 | -0.039078 | 0.027781 | 0.098138 | 0.056847 | -0.011553 | 0.052173 | 79.844 | Yes |
| rs2927437 | 19 | 45241638 | G/A | -0.059587 | 0.012764 | 0.029905 | 0.025359 | -0.041283 | 0.023677 | -0.004978 | 0.012153 | -0.009538 | 0.024207 | 0.040199 | 0.022643 | 21.794 | No |
| rs4803759 | 19 | 45327459 | C/T | 0.098003 | 0.011487 | 0.000575 | 0.023200 | -0.002352 | 0.021168 | 0.011577 | 0.010908 | -0.021384 | 0.022074 | -0.002796 | 0.020153 | 72.789 | Yes |
| rs394353 | 19 | 45367473 | G/A | 0.075982 | 0.010782 | -0.054851 | 0.021626 | -0.017648 | 0.019643 | 0.004442 | 0.010234 | -0.012724 | 0.020542 | 0.004047 | 0.018674 | 49.662 | Yes |
| rs429358 | 19 | 45411941 | C/T | 0.249871 | 0.013850 | 0.043345 | 0.028136 | -0.020927 | 0.026218 | -0.022410 | 0.013217 | -0.031414 | 0.026884 | 0.034541 | 0.025073 | 325.486 | Yes |
| rs7412 | 19 | 45412079 | T/C | -0.594515 | 0.018296 | -0.005659 | 0.037737 | -0.045700 | 0.034978 | 0.028611 | 0.017459 | 0.045392 | 0.035904 | -0.059544 | 0.033339 | 1055.877 | Yes |
| rs2207132 | 20 | 39142516 | A/G | 0.190220 | 0.027171 | -0.131188 | 0.053917 | 0.040206 | 0.051595 | 0.025296 | 0.025860 | -0.109372 | 0.051196 | 0.018152 | 0.049295 | 49.012 | Yes |

**Table S626:** Non-HDL cholesterol → Cigarettes per day (37 SNPs, 24 at the stricter selection threshold)

| | | | | Exposure | | | | | | Outcome | | | | | | | |
|---|---|---|---|---|---|---|---|---|---|---|---|---|---|---|---|---|---|
| SNP | Chr | Position (bp) | EA/OA | $\hat{\gamma}_o$ | SE | $\hat{\gamma}_f$ | SE | $\hat{\gamma}_m$ | SE | $\hat{\beta}_o$ | SE | $\hat{\beta}_f$ | SE | $\hat{\beta}_m$ | SE | $F$ | Strict |
| rs77054090 | 1 | 30757968 | A/G | -0.124099 | 0.026277 | 0.190887 | 0.052958 | 0.035355 | 0.048820 | -0.035594 | 0.046717 | -0.034037 | 0.101759 | 0.109987 | 0.095074 | 22.304 | No |
| rs11591147 | 1 | 55505647 | T/G | -0.534955 | 0.038307 | 0.091616 | 0.080604 | 0.000843 | 0.076843 | 0.058360 | 0.065113 | -0.118454 | 0.151802 | 0.051101 | 0.142755 | 195.020 | Yes |
| rs12740374 | 1 | 109817590 | T/G | -0.151554 | 0.012005 | -0.045952 | 0.024528 | 0.009833 | 0.023050 | 0.001239 | 0.021143 | 0.025199 | 0.046541 | -0.031885 | 0.043928 | 159.371 | Yes |
| rs557933 | 1 | 234853268 | C/A | 0.062241 | 0.010750 | -0.020164 | 0.021865 | -0.011960 | 0.019857 | -0.016411 | 0.019229 | 0.033031 | 0.040586 | 0.006806 | 0.036886 | 33.522 | Yes |
| rs693 | 2 | 21232195 | A/G | 0.107605 | 0.010096 | -0.001668 | 0.020458 | -0.000595 | 0.019091 | -0.013203 | 0.017877 | 0.033967 | 0.037550 | -0.010217 | 0.034912 | 113.597 | Yes |
| rs1260326 | 2 | 27730940 | C/T | -0.051151 | 0.010288 | -0.025181 | 0.020881 | 0.013902 | 0.019475 | -0.011670 | 0.018312 | -0.010800 | 0.039325 | 0.027206 | 0.036839 | 24.720 | No |
| rs41360247 | 2 | 44073656 | C/T | -0.118726 | 0.020727 | -0.065850 | 0.042640 | 0.031619 | 0.040045 | 0.017290 | 0.035986 | -0.002147 | 0.077848 | -0.026696 | 0.071036 | 32.811 | Yes |
| rs2430386 | 2 | 63178111 | T/C | 0.053393 | 0.010623 | -0.059297 | 0.021467 | -0.003979 | 0.019631 | -0.009583 | 0.018957 | 0.015484 | 0.040807 | -0.006534 | 0.037071 | 25.262 | No |
| rs1020526 | 4 | 66202712 | C/T | 0.051396 | 0.010676 | -0.046239 | 0.021244 | -0.045896 | 0.019444 | 0.008776 | 0.018738 | -0.034748 | 0.039406 | 0.020935 | 0.036076 | 23.176 | No |
| rs12916 | 5 | 74656539 | C/T | 0.086763 | 0.010336 | -0.008921 | 0.020842 | -0.000029 | 0.019493 | -0.020103 | 0.018304 | 0.009752 | 0.039081 | 0.025135 | 0.036168 | 70.463 | Yes |
| rs11134525 | 5 | 156480648 | T/A | 0.082328 | 0.011024 | -0.081562 | 0.022290 | 0.007726 | 0.020399 | -0.017620 | 0.019564 | 0.003570 | 0.041471 | 0.041230 | 0.037765 | 55.772 | Yes |
| rs2040748 | 6 | 31243785 | T/G | 0.073502 | 0.012859 | -0.009288 | 0.026129 | -0.071525 | 0.024088 | -0.002804 | 0.022921 | 0.017564 | 0.050131 | -0.012250 | 0.046273 | 32.673 | Yes |
| rs11753995 | 6 | 160575366 | A/G | 0.073938 | 0.013737 | -0.025252 | 0.027847 | -0.024202 | 0.025657 | -0.038035 | 0.024630 | 0.060571 | 0.052590 | 0.005441 | 0.047718 | 28.970 | No |
| rs74617384 | 6 | 160997118 | T/A | 0.136090 | 0.018381 | 0.015448 | 0.036804 | -0.025823 | 0.034342 | 0.057663 | 0.032871 | -0.034004 | 0.070632 | -0.083515 | 0.065056 | 54.817 | Yes |
| rs983309 | 8 | 9177732 | G/T | 0.071566 | 0.015571 | -0.019011 | 0.031384 | -0.031486 | 0.029483 | 0.000480 | 0.027528 | -0.043182 | 0.059685 | 0.044225 | 0.054852 | 21.124 | No |
| rs2081687 | 8 | 59388565 | C/T | -0.061182 | 0.010721 | 0.050694 | 0.021659 | -0.008044 | 0.020175 | 0.021565 | 0.019168 | 0.006822 | 0.041461 | -0.061715 | 0.038186 | 32.567 | Yes |
| rs6982502 | 8 | 126479362 | T/C | -0.082872 | 0.010056 | 0.052132 | 0.020560 | -0.039720 | 0.019211 | -0.001854 | 0.017814 | 0.004395 | 0.039002 | -0.011671 | 0.036366 | 67.915 | Yes |
| rs2254819 | 9 | 107666414 | C/T | -0.052062 | 0.010073 | 0.063226 | 0.020432 | -0.006976 | 0.018916 | -0.011506 | 0.017913 | -0.051819 | 0.038363 | 0.066208 | 0.035583 | 26.713 | No |
| rs635634 | 9 | 136155000 | T/C | 0.099374 | 0.013039 | -0.022427 | 0.026373 | -0.010540 | 0.024736 | -0.000261 | 0.023135 | -0.032385 | 0.050478 | 0.025775 | 0.047523 | 58.084 | Yes |

**Table S626:** Non-HDL cholesterol → Cigarettes per day (37 SNPs, 24 at the stricter selection threshold) (continued)

| | | | | Exposure | | | | | | Outcome | | | | | | | |
|---|---|---|---|---|---|---|---|---|---|---|---|---|---|---|---|---|---|
| SNP | Chr | Position (bp) | EA/OA | $\hat{\gamma}_o$ | SE | $\hat{\gamma}_f$ | SE | $\hat{\gamma}_m$ | SE | $\hat{\beta}_o$ | SE | $\hat{\beta}_f$ | SE | $\hat{\beta}_m$ | SE | $F$ | Strict |
| rs174535 | 11 | 61551356 | C/T | -0.048767 | 0.010563 | -0.018356 | 0.021287 | 0.031691 | 0.019802 | -0.022354 | 0.018631 | 0.060855 | 0.040157 | -0.032858 | 0.037483 | 21.315 | No |
| rs11604424 | 11 | 116651115 | T/C | -0.083335 | 0.012959 | 0.031092 | 0.026308 | -0.003560 | 0.024222 | 0.035583 | 0.023123 | -0.008863 | 0.049611 | -0.069020 | 0.045802 | 41.353 | Yes |
| rs73632737 | 11 | 126226775 | C/G | 0.092602 | 0.019340 | -0.010246 | 0.037957 | -0.028165 | 0.035560 | 0.034520 | 0.034588 | -0.027156 | 0.070891 | -0.027281 | 0.066170 | 22.926 | No |
| rs11158871 | 14 | 71091142 | T/C | -0.054319 | 0.011401 | 0.032524 | 0.023076 | 0.036829 | 0.020930 | -0.000677 | 0.020283 | -0.024107 | 0.043340 | 0.009017 | 0.039235 | 22.700 | No |
| rs2287997 | 16 | 72140553 | A/G | 0.092781 | 0.013321 | -0.033082 | 0.027182 | -0.013591 | 0.025449 | 0.007411 | 0.023466 | -0.035165 | 0.049354 | 0.023769 | 0.045571 | 48.511 | Yes |
| rs11079784 | 17 | 45702280 | C/T | -0.052492 | 0.010044 | 0.013564 | 0.020380 | 0.023454 | 0.019037 | 0.014585 | 0.017751 | -0.069722 | 0.037385 | 0.021810 | 0.034940 | 27.313 | No |
| rs77542162 | 17 | 67081278 | G/A | 0.188305 | 0.033340 | 0.001264 | 0.065288 | -0.027366 | 0.062250 | 0.075889 | 0.054912 | -0.158637 | 0.111986 | 0.019089 | 0.110964 | 31.900 | Yes |
| rs11668477 | 19 | 11195030 | G/A | -0.152014 | 0.012327 | -0.013635 | 0.024729 | 0.034372 | 0.023169 | 0.007278 | 0.021923 | -0.035327 | 0.045540 | 0.008673 | 0.042886 | 152.073 | Yes |
| rs2738447 | 19 | 11227480 | C/A | 0.063867 | 0.010708 | -0.008607 | 0.021704 | 0.006983 | 0.019826 | -0.001942 | 0.019109 | 0.033280 | 0.040060 | -0.023410 | 0.036449 | 35.574 | Yes |
| rs56255430 | 19 | 19477877 | C/A | -0.138186 | 0.018357 | 0.012213 | 0.037110 | 0.013793 | 0.034439 | -0.064497 | 0.032625 | 0.001717 | 0.069346 | 0.146663 | 0.064035 | 56.666 | Yes |
| rs2651106 | 19 | 35440959 | G/A | -0.055104 | 0.011513 | 0.068019 | 0.023351 | 0.038334 | 0.021359 | -0.010738 | 0.020429 | -0.012516 | 0.043018 | 0.028235 | 0.038700 | 22.908 | No |
| rs2965157 | 19 | 45176340 | C/T | -0.260131 | 0.029112 | -0.030956 | 0.058931 | -0.012280 | 0.054277 | -0.102270 | 0.052635 | 0.037829 | 0.112099 | 0.141959 | 0.103859 | 79.844 | Yes |
| rs2927437 | 19 | 45241638 | G/A | -0.059587 | 0.012764 | 0.029905 | 0.025359 | -0.041283 | 0.023677 | 0.045608 | 0.022336 | -0.098655 | 0.046373 | 0.007343 | 0.042923 | 21.794 | No |
| rs4803759 | 19 | 45327459 | C/T | 0.098003 | 0.011487 | 0.000575 | 0.023200 | -0.002352 | 0.021168 | 0.018344 | 0.020542 | -0.064663 | 0.043891 | 0.027375 | 0.039291 | 72.789 | Yes |
| rs394353 | 19 | 45367473 | G/A | 0.075982 | 0.010782 | -0.054851 | 0.021626 | -0.017648 | 0.019643 | 0.012076 | 0.019229 | -0.017156 | 0.039797 | -0.015822 | 0.036140 | 49.662 | Yes |
| rs429358 | 19 | 45411941 | C/T | 0.249871 | 0.013850 | 0.043345 | 0.028136 | -0.020927 | 0.026218 | -0.035880 | 0.024526 | 0.025516 | 0.051946 | 0.044635 | 0.048448 | 325.486 | Yes |
| rs7412 | 19 | 45412079 | T/C | -0.594515 | 0.018296 | -0.005659 | 0.037737 | -0.045700 | 0.034978 | 0.048232 | 0.032566 | -0.064632 | 0.070198 | -0.015307 | 0.064118 | 1055.877 | Yes |
| rs2207132 | 20 | 39142516 | A/G | 0.190220 | 0.027171 | -0.131188 | 0.053917 | 0.040206 | 0.051595 | -0.024027 | 0.048794 | 0.031857 | 0.100882 | -0.000569 | 0.096360 | 49.012 | Yes |

**Table S627:** Non-HDL cholesterol → Cognitive performance (37 SNPs, 24 at the stricter selection threshold)

| | | | | Exposure | | | | | | Outcome | | | | | | | |
|---|---|---|---|---|---|---|---|---|---|---|---|---|---|---|---|---|---|
| SNP | Chr | Position (bp) | EA/OA | $\hat{\gamma}_o$ | SE | $\hat{\gamma}_f$ | SE | $\hat{\gamma}_m$ | SE | $\hat{\beta}_o$ | SE | $\hat{\beta}_f$ | SE | $\hat{\beta}_m$ | SE | $F$ | Strict |
| rs77054090 | 1 | 30757968 | A/G | -0.124099 | 0.026277 | 0.190887 | 0.052958 | 0.035355 | 0.048820 | 0.038664 | 0.039336 | -0.038000 | 0.078734 | -0.070419 | 0.075612 | 22.304 | No |
| rs11591147 | 1 | 55505647 | T/G | -0.534955 | 0.038307 | 0.091616 | 0.080604 | 0.000843 | 0.076843 | 0.014178 | 0.057854 | -0.033139 | 0.115736 | -0.008205 | 0.111420 | 195.020 | Yes |
| rs12740374 | 1 | 109817590 | T/G | -0.151554 | 0.012005 | -0.045952 | 0.024528 | 0.009833 | 0.023050 | -0.000528 | 0.018615 | 0.080764 | 0.037067 | -0.080435 | 0.035159 | 159.371 | Yes |
| rs557933 | 1 | 234853268 | C/A | 0.062241 | 0.010750 | -0.020164 | 0.021865 | -0.011960 | 0.019857 | 0.001430 | 0.016562 | 0.026051 | 0.033287 | -0.041345 | 0.030140 | 33.522 | Yes |
| rs693 | 2 | 21232195 | A/G | 0.107605 | 0.010096 | -0.001668 | 0.020458 | -0.000595 | 0.019091 | -0.006092 | 0.015583 | 0.015370 | 0.030931 | -0.009105 | 0.029036 | 113.597 | Yes |
| rs1260326 | 2 | 27730940 | C/T | -0.051151 | 0.010288 | -0.025181 | 0.020881 | 0.013902 | 0.019475 | 0.010152 | 0.015790 | -0.034604 | 0.031393 | 0.031727 | 0.029542 | 24.720 | No |
| rs41360247 | 2 | 44073656 | C/T | -0.118726 | 0.020727 | -0.065850 | 0.042640 | 0.031619 | 0.040045 | -0.033129 | 0.031652 | 0.121967 | 0.064509 | -0.044320 | 0.060980 | 32.811 | Yes |
| rs2430386 | 2 | 63178111 | T/C | 0.053393 | 0.010623 | -0.059297 | 0.021467 | -0.003979 | 0.019631 | 0.030442 | 0.016243 | -0.042258 | 0.032219 | -0.014278 | 0.029745 | 25.262 | No |
| rs1020526 | 4 | 66202712 | C/T | 0.051396 | 0.010676 | -0.046239 | 0.021244 | -0.045896 | 0.019444 | 0.019164 | 0.016324 | -0.002477 | 0.031703 | -0.058602 | 0.029230 | 23.176 | No |
| rs12916 | 5 | 74656539 | C/T | 0.086763 | 0.010336 | -0.008921 | 0.020842 | -0.000029 | 0.019493 | -0.000812 | 0.015861 | 0.047974 | 0.030967 | -0.030979 | 0.029550 | 70.463 | Yes |
| rs11134525 | 5 | 156480648 | T/A | 0.082328 | 0.011024 | -0.081562 | 0.022290 | 0.007726 | 0.020399 | 0.028668 | 0.017073 | -0.024645 | 0.033614 | -0.023019 | 0.030932 | 55.772 | Yes |
| rs2040748 | 6 | 31243785 | T/G | 0.073502 | 0.012859 | -0.009288 | 0.026129 | -0.071525 | 0.024088 | -0.009428 | 0.019993 | -0.015884 | 0.038838 | 0.024714 | 0.036014 | 32.673 | Yes |
| rs11753995 | 6 | 160575366 | A/G | 0.073938 | 0.013737 | -0.025252 | 0.027847 | -0.024202 | 0.025657 | 0.027829 | 0.020997 | 0.013171 | 0.041630 | -0.061534 | 0.038533 | 28.970 | No |
| rs74617384 | 6 | 160997118 | T/A | 0.136090 | 0.018381 | 0.015448 | 0.036804 | -0.025823 | 0.034342 | -0.052174 | 0.028074 | 0.096351 | 0.055017 | 0.007727 | 0.052264 | 54.817 | Yes |
| rs983309 | 8 | 9177732 | G/T | 0.071566 | 0.015571 | -0.019011 | 0.031384 | -0.031486 | 0.029483 | 0.026234 | 0.023481 | 0.033547 | 0.048393 | -0.073807 | 0.045587 | 21.124 | No |
| rs2081687 | 8 | 59388565 | C/T | -0.061182 | 0.010721 | 0.050694 | 0.021659 | -0.008044 | 0.020175 | -0.032401 | 0.016385 | 0.064999 | 0.032618 | 0.003580 | 0.030843 | 32.567 | Yes |
| rs6982502 | 8 | 126479362 | T/C | -0.082872 | 0.010056 | 0.052132 | 0.020560 | -0.039720 | 0.019211 | 0.005348 | 0.015522 | -0.036585 | 0.031270 | 0.017807 | 0.029228 | 67.915 | Yes |
| rs2254819 | 9 | 107666414 | C/T | -0.052062 | 0.010073 | 0.063226 | 0.020432 | -0.006976 | 0.018916 | 0.009586 | 0.015386 | 0.006407 | 0.030481 | -0.031525 | 0.028274 | 26.713 | No |
| rs635634 | 9 | 136155000 | T/C | 0.099374 | 0.013039 | -0.022427 | 0.026373 | -0.010540 | 0.024736 | 0.004306 | 0.019776 | 0.002847 | 0.039603 | -0.035260 | 0.037854 | 58.084 | Yes |

**Table S627:** Non-HDL cholesterol → Cognitive performance (37 SNPs, 24 at the stricter selection threshold) (continued)

| | | | | Exposure | | | | | | Outcome | | | | | | | |
|---|---|---|---|---|---|---|---|---|---|---|---|---|---|---|---|---|---|
| SNP | Chr | Position (bp) | EA/OA | $\hat{\gamma}_o$ | SE | $\hat{\gamma}_f$ | SE | $\hat{\gamma}_m$ | SE | $\hat{\beta}_o$ | SE | $\hat{\beta}_f$ | SE | $\hat{\beta}_m$ | SE | $F$ | Strict |
| rs174535 | 11 | 61551356 | C/T | -0.048767 | 0.010563 | -0.018356 | 0.021287 | 0.031691 | 0.019802 | 0.029159 | 0.016132 | -0.017954 | 0.031846 | -0.010706 | 0.029800 | 21.315 | No |
| rs11604424 | 11 | 116651115 | T/C | -0.083335 | 0.012959 | 0.031092 | 0.026308 | -0.003560 | 0.024222 | 0.005946 | 0.020033 | -0.032038 | 0.039618 | -0.000832 | 0.036272 | 41.353 | Yes |
| rs73632737 | 11 | 126226775 | C/G | 0.092602 | 0.019340 | -0.010246 | 0.037957 | -0.028165 | 0.035560 | 0.000859 | 0.029792 | 0.056361 | 0.057178 | -0.057116 | 0.055243 | 22.926 | No |
| rs11158871 | 14 | 71091142 | T/C | -0.054319 | 0.011401 | 0.032524 | 0.023076 | 0.036829 | 0.020930 | -0.005505 | 0.017445 | 0.030669 | 0.034530 | -0.019876 | 0.031661 | 22.700 | No |
| rs2287997 | 16 | 72140553 | A/G | 0.092781 | 0.013321 | -0.033082 | 0.027182 | -0.013591 | 0.025449 | -0.047226 | 0.020287 | 0.000848 | 0.040186 | 0.066142 | 0.038173 | 48.511 | Yes |
| rs11079784 | 17 | 45702280 | C/T | -0.052492 | 0.010044 | 0.013564 | 0.020380 | 0.023454 | 0.019037 | -0.009072 | 0.015363 | 0.037193 | 0.030353 | -0.025768 | 0.028404 | 27.313 | No |
| rs77542162 | 17 | 67081278 | G/A | 0.188305 | 0.033340 | 0.001264 | 0.065288 | -0.027366 | 0.062250 | 0.022907 | 0.050964 | 0.014855 | 0.100255 | -0.068754 | 0.097428 | 31.900 | Yes |
| rs11668477 | 19 | 11195030 | G/A | -0.152014 | 0.012327 | -0.013635 | 0.024729 | 0.034372 | 0.023169 | 0.033565 | 0.019001 | -0.010365 | 0.037477 | -0.064663 | 0.035403 | 152.073 | Yes |
| rs2738447 | 19 | 11227480 | C/A | 0.063867 | 0.010708 | -0.008607 | 0.021704 | 0.006983 | 0.019826 | 0.015431 | 0.016475 | -0.032934 | 0.033023 | 0.005145 | 0.030304 | 35.574 | Yes |
| rs56255430 | 19 | 19477877 | C/A | -0.138186 | 0.018357 | 0.012213 | 0.037110 | 0.013793 | 0.034439 | 0.029509 | 0.028270 | -0.037093 | 0.054835 | -0.039204 | 0.051328 | 56.666 | Yes |
| rs2651106 | 19 | 35440959 | G/A | -0.055104 | 0.011513 | 0.068019 | 0.023351 | 0.038334 | 0.021359 | 0.015909 | 0.017763 | -0.018214 | 0.035830 | -0.012234 | 0.033025 | 22.908 | No |
| rs2965157 | 19 | 45176340 | C/T | -0.260131 | 0.029112 | -0.030956 | 0.058931 | -0.012280 | 0.054277 | 0.027668 | 0.045304 | -0.086133 | 0.092867 | 0.038096 | 0.082148 | 79.844 | Yes |
| rs2927437 | 19 | 45241638 | G/A | -0.059587 | 0.012764 | 0.029905 | 0.025359 | -0.041283 | 0.023677 | 0.001692 | 0.019717 | -0.027145 | 0.038193 | 0.022591 | 0.035585 | 21.794 | No |
| rs4803759 | 19 | 45327459 | C/T | 0.098003 | 0.011487 | 0.000575 | 0.023200 | -0.002352 | 0.021168 | -0.014875 | 0.017641 | 0.002967 | 0.034962 | -0.009015 | 0.032056 | 72.789 | Yes |
| rs394353 | 19 | 45367473 | G/A | 0.075982 | 0.010782 | -0.054851 | 0.021626 | -0.017648 | 0.019643 | -0.001931 | 0.016610 | 0.001333 | 0.032260 | 0.004294 | 0.029596 | 49.662 | Yes |
| rs429358 | 19 | 45411941 | C/T | 0.249871 | 0.013850 | 0.043345 | 0.028136 | -0.020927 | 0.026218 | 0.001377 | 0.021254 | -0.013796 | 0.042335 | -0.003599 | 0.039876 | 325.486 | Yes |
| rs7412 | 19 | 45412079 | T/C | -0.594515 | 0.018296 | -0.005659 | 0.037737 | -0.045700 | 0.034978 | -0.005748 | 0.028625 | -0.004358 | 0.057288 | 0.008741 | 0.054304 | 1055.877 | Yes |
| rs2207132 | 20 | 39142516 | A/G | 0.190220 | 0.027171 | -0.131188 | 0.053917 | 0.040206 | 0.051595 | -0.024586 | 0.041277 | -0.119371 | 0.080237 | 0.156777 | 0.077133 | 49.012 | Yes |

**Table S628:** Non-HDL cholesterol → Depressive symptoms (37 SNPs, 24 at the stricter selection threshold)

| | | | | Exposure | | | | | | Outcome | | | | | | | |
|---|---|---|---|---|---|---|---|---|---|---|---|---|---|---|---|---|---|
| SNP | Chr | Position (bp) | EA/OA | $\hat{\gamma}_o$ | SE | $\hat{\gamma}_f$ | SE | $\hat{\gamma}_m$ | SE | $\hat{\beta}_o$ | SE | $\hat{\beta}_f$ | SE | $\hat{\beta}_m$ | SE | $F$ | Strict |
| rs77054090 | 1 | 30757968 | A/G | -0.124099 | 0.026277 | 0.190887 | 0.052958 | 0.035355 | 0.048820 | 0.024813 | 0.026779 | -0.024766 | 0.053624 | -0.023612 | 0.049367 | 22.304 | No |
| rs11591147 | 1 | 55505647 | T/G | -0.534955 | 0.038307 | 0.091616 | 0.080604 | 0.000843 | 0.076843 | 0.037782 | 0.039066 | -0.158113 | 0.080910 | 0.099943 | 0.076996 | 195.020 | Yes |
| rs12740374 | 1 | 109817590 | T/G | -0.151554 | 0.012005 | -0.045952 | 0.024528 | 0.009833 | 0.023050 | -0.001663 | 0.012251 | -0.051657 | 0.024799 | 0.051402 | 0.023307 | 159.371 | Yes |
| rs557933 | 1 | 234853268 | C/A | 0.062241 | 0.010750 | -0.020164 | 0.021865 | -0.011960 | 0.019857 | 0.006701 | 0.011047 | 0.006684 | 0.022124 | -0.015370 | 0.019996 | 33.522 | Yes |
| rs693 | 2 | 21232195 | A/G | 0.107605 | 0.010096 | -0.001668 | 0.020458 | -0.000595 | 0.019091 | 0.001522 | 0.010269 | -0.008263 | 0.020733 | 0.000446 | 0.019305 | 113.597 | Yes |
| rs1260326 | 2 | 27730940 | C/T | -0.051151 | 0.010288 | -0.025181 | 0.020881 | 0.013902 | 0.019475 | -0.000056 | 0.010491 | -0.001661 | 0.021111 | -0.007970 | 0.019612 | 24.720 | No |
| rs41360247 | 2 | 44073656 | C/T | -0.118726 | 0.020727 | -0.065850 | 0.042640 | 0.031619 | 0.040045 | 0.023410 | 0.021027 | -0.106098 | 0.043328 | 0.061148 | 0.040396 | 32.811 | Yes |
| rs2430386 | 2 | 63178111 | T/C | 0.053393 | 0.010623 | -0.059297 | 0.021467 | -0.003979 | 0.019631 | -0.001747 | 0.010906 | -0.015721 | 0.021855 | 0.018433 | 0.019916 | 25.262 | No |
| rs1020526 | 4 | 66202712 | C/T | 0.051396 | 0.010676 | -0.046239 | 0.021244 | -0.045896 | 0.019444 | 0.016029 | 0.010939 | 0.010536 | 0.021542 | -0.036761 | 0.019671 | 23.176 | No |
| rs12916 | 5 | 74656539 | C/T | 0.086763 | 0.010336 | -0.008921 | 0.020842 | -0.000029 | 0.019493 | -0.003318 | 0.010537 | -0.035401 | 0.021031 | 0.042349 | 0.019655 | 70.463 | Yes |
| rs11134525 | 5 | 156480648 | T/A | 0.082328 | 0.011024 | -0.081562 | 0.022290 | 0.007726 | 0.020399 | 0.021594 | 0.011280 | -0.036247 | 0.022669 | -0.002979 | 0.020677 | 55.772 | Yes |
| rs2040748 | 6 | 31243785 | T/G | 0.073502 | 0.012859 | -0.009288 | 0.026129 | -0.071525 | 0.024088 | -0.006351 | 0.013149 | -0.025714 | 0.026530 | 0.055648 | 0.024405 | 32.673 | Yes |
| rs11753995 | 6 | 160575366 | A/G | 0.073938 | 0.013737 | -0.025252 | 0.027847 | -0.024202 | 0.025657 | -0.000347 | 0.014031 | -0.010939 | 0.028180 | 0.013796 | 0.025834 | 28.970 | No |
| rs74617384 | 6 | 160997118 | T/A | 0.136090 | 0.018381 | 0.015448 | 0.036804 | -0.025823 | 0.034342 | -0.017289 | 0.018753 | -0.038045 | 0.037254 | 0.081628 | 0.034692 | 54.817 | Yes |
| rs983309 | 8 | 9177732 | G/T | 0.071566 | 0.015571 | -0.019011 | 0.031384 | -0.031486 | 0.029483 | 0.034837 | 0.015815 | -0.021271 | 0.031689 | -0.033911 | 0.029685 | 21.124 | No |
| rs2081687 | 8 | 59388565 | C/T | -0.061182 | 0.010721 | 0.050694 | 0.021659 | -0.008044 | 0.020175 | -0.011889 | 0.010930 | 0.047239 | 0.021924 | -0.023015 | 0.020437 | 32.567 | Yes |
| rs6982502 | 8 | 126479362 | T/C | -0.082872 | 0.010056 | 0.052132 | 0.020560 | -0.039720 | 0.019211 | 0.012407 | 0.010235 | 0.005758 | 0.020755 | -0.025083 | 0.019348 | 67.915 | Yes |
| rs2254819 | 9 | 107666414 | C/T | -0.052062 | 0.010073 | 0.063226 | 0.020432 | -0.006976 | 0.018916 | -0.014000 | 0.010258 | 0.022183 | 0.020729 | 0.000907 | 0.019176 | 26.713 | No |
| rs635634 | 9 | 136155000 | T/C | 0.099374 | 0.013039 | -0.022427 | 0.026373 | -0.010540 | 0.024736 | -0.003816 | 0.013264 | -0.000411 | 0.026650 | 0.007861 | 0.024983 | 58.084 | Yes |

**Table S628:** Non-HDL cholesterol $\rightarrow$ Depressive symptoms (37 SNPs, 24 at the stricter selection threshold) (continued)

| | | | | Exposure | | | | | | Outcome | | | | | | | |
|---|---|---|---|---|---|---|---|---|---|---|---|---|---|---|---|---|---|
| SNP | Chr | Position (bp) | EA/OA | $\hat{\gamma}_o$ | SE | $\hat{\gamma}_f$ | SE | $\hat{\gamma}_m$ | SE | $\hat{\beta}_o$ | SE | $\hat{\beta}_f$ | SE | $\hat{\beta}_m$ | SE | $F$ | Strict |
| rs174535 | 11 | 61551356 | C/T | -0.048767 | 0.010563 | -0.018356 | 0.021287 | 0.031691 | 0.019802 | 0.001220 | 0.010786 | 0.010831 | 0.021577 | -0.009296 | 0.019991 | 21.315 | No |
| rs11604424 | 11 | 116651115 | T/C | -0.083335 | 0.012959 | 0.031092 | 0.026308 | -0.003560 | 0.024222 | -0.003949 | 0.013227 | 0.008091 | 0.026786 | 0.002343 | 0.024544 | 41.353 | Yes |
| rs73632737 | 11 | 126226775 | C/G | 0.092602 | 0.019340 | -0.010246 | 0.037957 | -0.028165 | 0.035560 | 0.005466 | 0.019728 | -0.014577 | 0.038344 | 0.013056 | 0.035772 | 22.926 | No |
| rs11158871 | 14 | 71091142 | T/C | -0.054319 | 0.011401 | 0.032524 | 0.023076 | 0.036829 | 0.020930 | 0.000562 | 0.011668 | 0.024374 | 0.023396 | -0.027823 | 0.021160 | 22.700 | No |
| rs2287997 | 16 | 72140553 | A/G | 0.092781 | 0.013321 | -0.033082 | 0.027182 | -0.013591 | 0.025449 | 0.026967 | 0.013621 | -0.006896 | 0.027435 | -0.040029 | 0.025599 | 48.511 | Yes |
| rs11079784 | 17 | 45702280 | C/T | -0.052492 | 0.010044 | 0.013564 | 0.020380 | 0.023454 | 0.019037 | -0.008968 | 0.010207 | 0.044098 | 0.020527 | -0.014683 | 0.019155 | 27.313 | No |
| rs77542162 | 17 | 67081278 | G/A | 0.188305 | 0.033340 | 0.001264 | 0.065288 | -0.027366 | 0.062250 | -0.037897 | 0.033184 | 0.089578 | 0.066181 | -0.022806 | 0.063269 | 31.900 | Yes |
| rs11668477 | 19 | 11195030 | G/A | -0.152014 | 0.012327 | -0.013635 | 0.024729 | 0.034372 | 0.023169 | 0.029152 | 0.012589 | -0.054823 | 0.025184 | 0.000215 | 0.023543 | 152.073 | Yes |
| rs2738447 | 19 | 11227480 | C/A | 0.063867 | 0.010708 | -0.008607 | 0.021704 | 0.006983 | 0.019826 | 0.011920 | 0.011004 | -0.015672 | 0.022044 | -0.006133 | 0.020059 | 35.574 | Yes |
| rs56255430 | 19 | 19477877 | C/A | -0.138186 | 0.018357 | 0.012213 | 0.037110 | 0.013793 | 0.034439 | -0.003680 | 0.018715 | 0.082799 | 0.037554 | -0.070280 | 0.034980 | 56.666 | Yes |
| rs2651106 | 19 | 35440959 | G/A | -0.055104 | 0.011513 | 0.068019 | 0.023351 | 0.038334 | 0.021359 | -0.001646 | 0.011787 | -0.014228 | 0.023719 | 0.019633 | 0.021569 | 22.908 | No |
| rs2965157 | 19 | 45176340 | C/T | -0.260131 | 0.029112 | -0.030956 | 0.058931 | -0.012280 | 0.054277 | 0.030668 | 0.029629 | 0.081286 | 0.060323 | -0.139654 | 0.055086 | 79.844 | Yes |
| rs2927437 | 19 | 45241638 | G/A | -0.059587 | 0.012764 | 0.029905 | 0.025359 | -0.041283 | 0.023677 | 0.002100 | 0.012997 | 0.030522 | 0.025780 | -0.034269 | 0.024039 | 21.794 | No |
| rs4803759 | 19 | 45327459 | C/T | 0.098003 | 0.011487 | 0.000575 | 0.023200 | -0.002352 | 0.021168 | -0.004420 | 0.011758 | -0.033825 | 0.023653 | 0.049208 | 0.021528 | 72.789 | Yes |
| rs394353 | 19 | 45367473 | G/A | 0.075982 | 0.010782 | -0.054851 | 0.021626 | -0.017648 | 0.019643 | -0.010385 | 0.011070 | -0.005046 | 0.021923 | 0.029959 | 0.019868 | 49.662 | Yes |
| rs429358 | 19 | 45411941 | C/T | 0.249871 | 0.013850 | 0.043345 | 0.028136 | -0.020927 | 0.026218 | 0.006996 | 0.014134 | 0.023033 | 0.028553 | -0.028260 | 0.026589 | 325.486 | Yes |
| rs7412 | 19 | 45412079 | T/C | -0.594515 | 0.018296 | -0.005659 | 0.037737 | -0.045700 | 0.034978 | 0.033712 | 0.018710 | -0.027234 | 0.038154 | -0.037803 | 0.035330 | 1055.877 | Yes |
| rs2207132 | 20 | 39142516 | A/G | 0.190220 | 0.027171 | -0.131188 | 0.053917 | 0.040206 | 0.051595 | -0.027736 | 0.027570 | 0.028192 | 0.054243 | 0.001713 | 0.052048 | 49.012 | Yes |

**Table S629:** Non-HDL cholesterol → Diastolic blood pressure (37 SNPs, 24 at the stricter selection threshold)

| | | | | Exposure | | | | | | Outcome | | | | | | | |
|---|---|---|---|---|---|---|---|---|---|---|---|---|---|---|---|---|---|
| SNP | Chr | Position (bp) | EA/OA | $\hat{\gamma}_o$ | SE | $\hat{\gamma}_f$ | SE | $\hat{\gamma}_m$ | SE | $\hat{\beta}_o$ | SE | $\hat{\beta}_f$ | SE | $\hat{\beta}_m$ | SE | $F$ | Strict |
| rs77054090 | 1 | 30757968 | A/G | -0.124099 | 0.026277 | 0.190887 | 0.052958 | 0.035355 | 0.048820 | -0.017470 | 0.025877 | 0.004508 | 0.052434 | 0.032513 | 0.048428 | 22.304 | No |
| rs11591147 | 1 | 55505647 | T/G | -0.534955 | 0.038307 | 0.091616 | 0.080604 | 0.000843 | 0.076843 | 0.054928 | 0.037670 | 0.018378 | 0.079860 | -0.099013 | 0.076148 | 195.020 | Yes |
| rs12740374 | 1 | 109817590 | T/G | -0.151554 | 0.012005 | -0.045952 | 0.024528 | 0.009833 | 0.023050 | 0.017704 | 0.011820 | -0.012237 | 0.024236 | -0.017075 | 0.022797 | 159.371 | Yes |
| rs557933 | 1 | 234853268 | C/A | 0.062241 | 0.010750 | -0.020164 | 0.021865 | -0.011960 | 0.019857 | 0.000665 | 0.010583 | 0.005901 | 0.021550 | -0.008984 | 0.019533 | 33.522 | Yes |
| rs693 | 2 | 21232195 | A/G | 0.107605 | 0.010096 | -0.001668 | 0.020458 | -0.000595 | 0.019091 | 0.004663 | 0.009914 | -0.017875 | 0.020208 | 0.004323 | 0.018841 | 113.597 | Yes |
| rs1260326 | 2 | 27730940 | C/T | -0.051151 | 0.010288 | -0.025181 | 0.020881 | 0.013902 | 0.019475 | -0.004502 | 0.010127 | -0.006033 | 0.020583 | 0.014749 | 0.019152 | 24.720 | No |
| rs41360247 | 2 | 44073656 | C/T | -0.118726 | 0.020727 | -0.065850 | 0.042640 | 0.031619 | 0.040045 | -0.005655 | 0.020327 | -0.045619 | 0.042211 | 0.065924 | 0.039247 | 32.811 | Yes |
| rs2430386 | 2 | 63178111 | T/C | 0.053393 | 0.010623 | -0.059297 | 0.021467 | -0.003979 | 0.019631 | -0.008916 | 0.010446 | 0.010869 | 0.021232 | -0.003632 | 0.019411 | 25.262 | No |
| rs1020526 | 4 | 66202712 | C/T | 0.051396 | 0.010676 | -0.046239 | 0.021244 | -0.045896 | 0.019444 | 0.004952 | 0.010514 | -0.001094 | 0.020959 | -0.004898 | 0.019171 | 23.176 | No |
| rs12916 | 5 | 74656539 | C/T | 0.086763 | 0.010336 | -0.008921 | 0.020842 | -0.000029 | 0.019493 | 0.006044 | 0.010164 | -0.006130 | 0.020588 | 0.002748 | 0.019236 | 70.463 | Yes |
| rs11134525 | 5 | 156480648 | T/A | 0.082328 | 0.011024 | -0.081562 | 0.022290 | 0.007726 | 0.020399 | 0.014680 | 0.010840 | -0.033277 | 0.021983 | -0.005110 | 0.020106 | 55.772 | Yes |
| rs2040748 | 6 | 31243785 | T/G | 0.073502 | 0.012859 | -0.009288 | 0.026129 | -0.071525 | 0.024088 | 0.027695 | 0.012672 | -0.022101 | 0.025833 | -0.027717 | 0.023805 | 32.673 | Yes |
| rs11753995 | 6 | 160575366 | A/G | 0.073938 | 0.013737 | -0.025252 | 0.027847 | -0.024202 | 0.025657 | 0.003617 | 0.013491 | -0.031421 | 0.027495 | 0.023783 | 0.025288 | 28.970 | No |
| rs74617384 | 6 | 160997118 | T/A | 0.136090 | 0.018381 | 0.015448 | 0.036804 | -0.025823 | 0.034342 | 0.003883 | 0.018109 | -0.025557 | 0.036384 | 0.020626 | 0.033896 | 54.817 | Yes |
| rs983309 | 8 | 9177732 | G/T | 0.071566 | 0.015571 | -0.019011 | 0.031384 | -0.031486 | 0.029483 | 0.020664 | 0.015261 | -0.076182 | 0.030938 | 0.009947 | 0.029069 | 21.124 | No |
| rs2081687 | 8 | 59388565 | C/T | -0.061182 | 0.010721 | 0.050694 | 0.021659 | -0.008044 | 0.020175 | 0.003201 | 0.010527 | -0.000036 | 0.021401 | -0.013892 | 0.019962 | 32.567 | Yes |
| rs6982502 | 8 | 126479362 | T/C | -0.082872 | 0.010056 | 0.052132 | 0.020560 | -0.039720 | 0.019211 | 0.013986 | 0.009879 | -0.007616 | 0.020230 | -0.025651 | 0.018884 | 67.915 | Yes |
| rs2254819 | 9 | 107666414 | C/T | -0.052062 | 0.010073 | 0.063226 | 0.020432 | -0.006976 | 0.018916 | -0.007784 | 0.009899 | -0.009004 | 0.020139 | 0.027573 | 0.018665 | 26.713 | No |
| rs635634 | 9 | 136155000 | T/C | 0.099374 | 0.013039 | -0.022427 | 0.026373 | -0.010540 | 0.024736 | -0.030078 | 0.012817 | 0.011073 | 0.026040 | -0.003696 | 0.024424 | 58.084 | Yes |

**Table S629:** Non-HDL cholesterol → Diastolic blood pressure (37 SNPs, 24 at the stricter selection threshold) (continued)

| | | | | Exposure | | | | | | Outcome | | | | | | | |
| --- | --- | --- | --- | --- | --- | --- | --- | --- | --- | --- | --- | --- | --- | --- | --- | --- | --- |
| SNP | Chr | Position (bp) | EA/OA | $\hat{\gamma}_o$ | SE | $\hat{\gamma}_f$ | SE | $\hat{\gamma}_m$ | SE | $\hat{\beta}_o$ | SE | $\hat{\beta}_f$ | SE | $\hat{\beta}_m$ | SE | $F$ | Strict |
| rs174535 | 11 | 61551356 | C/T | -0.048767 | 0.010563 | -0.018356 | 0.021287 | 0.031691 | 0.019802 | 0.007930 | 0.010392 | -0.004214 | 0.021034 | 0.001677 | 0.019553 | 21.315 | No |
| rs11604424 | 11 | 116651115 | T/C | -0.083335 | 0.012959 | 0.031092 | 0.026308 | -0.003560 | 0.024222 | -0.004781 | 0.012740 | -0.000600 | 0.026078 | 0.003511 | 0.023974 | 41.353 | Yes |
| rs73632737 | 11 | 126226775 | C/G | 0.092602 | 0.019340 | -0.010246 | 0.037957 | -0.028165 | 0.035560 | 0.044465 | 0.018996 | -0.012658 | 0.037508 | -0.045949 | 0.035077 | 22.926 | No |
| rs11158871 | 14 | 71091142 | T/C | -0.054319 | 0.011401 | 0.032524 | 0.023076 | 0.036829 | 0.020930 | -0.002777 | 0.011210 | -0.002386 | 0.022754 | 0.013061 | 0.020650 | 22.700 | No |
| rs2287997 | 16 | 72140553 | A/G | 0.092781 | 0.013321 | -0.033082 | 0.027182 | -0.013591 | 0.025449 | 0.001672 | 0.013085 | -0.029222 | 0.026729 | 0.030527 | 0.024965 | 48.511 | Yes |
| rs11079784 | 17 | 45702280 | C/T | -0.052492 | 0.010044 | 0.013564 | 0.020380 | 0.023454 | 0.019037 | -0.003184 | 0.009854 | -0.002789 | 0.020060 | 0.007575 | 0.018743 | 27.313 | No |
| rs77542162 | 17 | 67081278 | G/A | 0.188305 | 0.033340 | 0.001264 | 0.065288 | -0.027366 | 0.062250 | -0.023498 | 0.032356 | 0.081126 | 0.064271 | -0.053499 | 0.061416 | 31.900 | Yes |
| rs11668477 | 19 | 11195030 | G/A | -0.152014 | 0.012327 | -0.013635 | 0.024729 | 0.034372 | 0.023169 | -0.015287 | 0.012119 | 0.030103 | 0.024509 | 0.016152 | 0.022985 | 152.073 | Yes |
| rs2738447 | 19 | 11227480 | C/A | 0.063867 | 0.010708 | -0.008607 | 0.021704 | 0.006983 | 0.019826 | -0.013832 | 0.010538 | 0.005828 | 0.021416 | 0.018910 | 0.019558 | 35.574 | Yes |
| rs56255430 | 19 | 19477877 | C/A | -0.138186 | 0.018357 | 0.012213 | 0.037110 | 0.013793 | 0.034439 | -0.008736 | 0.018030 | 0.010173 | 0.036823 | 0.044031 | 0.034160 | 56.666 | Yes |
| rs2651106 | 19 | 35440959 | G/A | -0.055104 | 0.011513 | 0.068019 | 0.023351 | 0.038334 | 0.021359 | -0.026380 | 0.011315 | 0.067630 | 0.023021 | -0.016558 | 0.021012 | 22.908 | No |
| rs2965157 | 19 | 45176340 | C/T | -0.260131 | 0.029112 | -0.030956 | 0.058931 | -0.012280 | 0.054277 | -0.028952 | 0.028619 | 0.120973 | 0.058723 | -0.057919 | 0.053842 | 79.844 | Yes |
| rs2927437 | 19 | 45241638 | G/A | -0.059587 | 0.012764 | 0.029905 | 0.025359 | -0.041283 | 0.023677 | -0.011630 | 0.012561 | 0.035028 | 0.025121 | -0.000838 | 0.023476 | 21.794 | No |
| rs4803759 | 19 | 45327459 | C/T | 0.098003 | 0.011487 | 0.000575 | 0.023200 | -0.002352 | 0.021168 | 0.006330 | 0.011295 | -0.024423 | 0.022944 | 0.013466 | 0.020918 | 72.789 | Yes |
| rs394353 | 19 | 45367473 | G/A | 0.075982 | 0.010782 | -0.054851 | 0.021626 | -0.017648 | 0.019643 | -0.003709 | 0.010606 | 0.015183 | 0.021322 | -0.013538 | 0.019362 | 49.662 | Yes |
| rs429358 | 19 | 45411941 | C/T | 0.249871 | 0.013850 | 0.043345 | 0.028136 | -0.020927 | 0.026218 | 0.008557 | 0.013654 | -0.045127 | 0.027871 | 0.008695 | 0.025975 | 325.486 | Yes |
| rs7412 | 19 | 45412079 | T/C | -0.594515 | 0.018296 | -0.005659 | 0.037737 | -0.045700 | 0.034978 | -0.020844 | 0.017995 | 0.048009 | 0.037178 | -0.006564 | 0.034606 | 1055.877 | Yes |
| rs2207132 | 20 | 39142516 | A/G | 0.190220 | 0.027171 | -0.131188 | 0.053917 | 0.040206 | 0.051595 | 0.017499 | 0.026697 | 0.001233 | 0.053095 | -0.018020 | 0.050993 | 49.012 | Yes |

**Table S630:** Non-HDL cholesterol $\rightarrow$ Drinks per week (37 SNPs, 24 at the stricter selection threshold)

| | | | | Exposure | | | | | | Outcome | | | | | | | |
|---|---|---|---|---|---|---|---|---|---|---|---|---|---|---|---|---|---|
| SNP | Chr | Position (bp) | EA/OA | $\hat{\gamma}_o$ | SE | $\hat{\gamma}_f$ | SE | $\hat{\gamma}_m$ | SE | $\hat{\beta}_o$ | SE | $\hat{\beta}_f$ | SE | $\hat{\beta}_m$ | SE | $F$ | Strict |
| rs77054090 | 1 | 30757968 | A/G | -0.124099 | 0.026277 | 0.190887 | 0.052958 | 0.035355 | 0.048820 | 0.018655 | 0.046038 | -0.019069 | 0.093477 | -0.024623 | 0.088293 | 22.304 | No |
| rs11591147 | 1 | 55505647 | T/G | -0.534955 | 0.038307 | 0.091616 | 0.080604 | 0.000843 | 0.076843 | -0.114782 | 0.062738 | 0.271814 | 0.133767 | -0.038420 | 0.126846 | 195.020 | Yes |
| rs12740374 | 1 | 109817590 | T/G | -0.151554 | 0.012005 | -0.045952 | 0.024528 | 0.009833 | 0.023050 | -0.021576 | 0.020832 | 0.003852 | 0.042911 | 0.045822 | 0.041006 | 159.371 | Yes |
| rs557933 | 1 | 234853268 | C/A | 0.062241 | 0.010750 | -0.020164 | 0.021865 | -0.011960 | 0.019857 | 0.012424 | 0.018787 | -0.025751 | 0.036917 | 0.004042 | 0.033646 | 33.522 | Yes |
| rs693 | 2 | 21232195 | A/G | 0.107605 | 0.010096 | -0.001668 | 0.020458 | -0.000595 | 0.019091 | 0.009216 | 0.017352 | 0.008788 | 0.035058 | -0.020776 | 0.032841 | 113.597 | Yes |
| rs1260326 | 2 | 27730940 | C/T | -0.051151 | 0.010288 | -0.025181 | 0.020881 | 0.013902 | 0.019475 | 0.008619 | 0.017645 | 0.021919 | 0.035637 | 0.018809 | 0.033240 | 24.720 | No |
| rs41360247 | 2 | 44073656 | C/T | -0.118726 | 0.020727 | -0.065850 | 0.042640 | 0.031619 | 0.040045 | -0.034489 | 0.035483 | 0.031456 | 0.073100 | 0.045012 | 0.069385 | 32.811 | Yes |
| rs2430386 | 2 | 63178111 | T/C | 0.053393 | 0.010623 | -0.059297 | 0.021467 | -0.003979 | 0.019631 | -0.004177 | 0.018606 | 0.018952 | 0.036708 | -0.015460 | 0.033548 | 25.262 | No |
| rs1020526 | 4 | 66202712 | C/T | 0.051396 | 0.010676 | -0.046239 | 0.021244 | -0.045896 | 0.019444 | 0.016891 | 0.018521 | -0.048682 | 0.036758 | 0.005247 | 0.033575 | 23.176 | No |
| rs12916 | 5 | 74656539 | C/T | 0.086763 | 0.010336 | -0.008921 | 0.020842 | -0.000029 | 0.019493 | -0.038487 | 0.017943 | 0.077578 | 0.035142 | 0.003335 | 0.033100 | 70.463 | Yes |
| rs11134525 | 5 | 156480648 | T/A | 0.082328 | 0.011024 | -0.081562 | 0.022290 | 0.007726 | 0.020399 | -0.011686 | 0.019211 | -0.023929 | 0.038720 | 0.039732 | 0.035241 | 55.772 | Yes |
| rs2040748 | 6 | 31243785 | T/G | 0.073502 | 0.012859 | -0.009288 | 0.026129 | -0.071525 | 0.024088 | -0.049809 | 0.022462 | 0.033153 | 0.045010 | 0.051411 | 0.041631 | 32.673 | Yes |
| rs11753995 | 6 | 160575366 | A/G | 0.073938 | 0.013737 | -0.025252 | 0.027847 | -0.024202 | 0.025657 | -0.003725 | 0.023981 | -0.005953 | 0.048271 | -0.020535 | 0.044222 | 28.970 | No |
| rs74617384 | 6 | 160997118 | T/A | 0.136090 | 0.018381 | 0.015448 | 0.036804 | -0.025823 | 0.034342 | 0.009370 | 0.032010 | 0.077514 | 0.061808 | -0.084462 | 0.059294 | 54.817 | Yes |
| rs983309 | 8 | 9177732 | G/T | 0.071566 | 0.015571 | -0.019011 | 0.031384 | -0.031486 | 0.029483 | 0.018748 | 0.026554 | 0.058424 | 0.053701 | -0.047218 | 0.050578 | 21.124 | No |
| rs2081687 | 8 | 59388565 | C/T | -0.061182 | 0.010721 | 0.050694 | 0.021659 | -0.008044 | 0.020175 | -0.036554 | 0.018469 | -0.003008 | 0.037297 | 0.073985 | 0.034772 | 32.567 | Yes |
| rs6982502 | 8 | 126479362 | T/C | -0.082872 | 0.010056 | 0.052132 | 0.020560 | -0.039720 | 0.019211 | -0.004702 | 0.017391 | 0.021803 | 0.035582 | 0.004798 | 0.033454 | 67.915 | Yes |
| rs2254819 | 9 | 107666414 | C/T | -0.052062 | 0.010073 | 0.063226 | 0.020432 | -0.006976 | 0.018916 | -0.011587 | 0.017401 | 0.071121 | 0.034946 | -0.037697 | 0.032239 | 26.713 | No |
| rs635634 | 9 | 136155000 | T/C | 0.099374 | 0.013039 | -0.022427 | 0.026373 | -0.010540 | 0.024736 | -0.014594 | 0.022562 | 0.021039 | 0.045345 | 0.013155 | 0.042957 | 58.084 | Yes |

**Table S630:** Non-HDL cholesterol → Drinks per week (37 SNPs, 24 at the stricter selection threshold) (continued)

| | | | | Exposure | | | | | | Outcome | | | | | | | |
|---|---|---|---|---|---|---|---|---|---|---|---|---|---|---|---|---|---|
| SNP | Chr | Position (bp) | EA/OA | $\hat{\gamma}_o$ | SE | $\hat{\gamma}_f$ | SE | $\hat{\gamma}_m$ | SE | $\hat{\beta}_o$ | SE | $\hat{\beta}_f$ | SE | $\hat{\beta}_m$ | SE | $F$ | Strict |
| rs174535 | 11 | 61551356 | C/T | -0.048767 | 0.010563 | -0.018356 | 0.021287 | 0.031691 | 0.019802 | -0.034047 | 0.018496 | 0.047517 | 0.036494 | 0.007494 | 0.033962 | 21.315 | No |
| rs11604424 | 11 | 116651115 | T/C | -0.083335 | 0.012959 | 0.031092 | 0.026308 | -0.003560 | 0.024222 | 0.013015 | 0.022671 | -0.013807 | 0.046357 | -0.022105 | 0.042835 | 41.353 | Yes |
| rs73632737 | 11 | 126226775 | C/G | 0.092602 | 0.019340 | -0.010246 | 0.037957 | -0.028165 | 0.035560 | -0.018328 | 0.033671 | -0.053210 | 0.066508 | 0.083086 | 0.062025 | 22.926 | No |
| rs11158871 | 14 | 71091142 | T/C | -0.054319 | 0.011401 | 0.032524 | 0.023076 | 0.036829 | 0.020930 | -0.014089 | 0.019775 | 0.046553 | 0.039409 | -0.010203 | 0.035860 | 22.700 | No |
| rs2287997 | 16 | 72140553 | A/G | 0.092781 | 0.013321 | -0.033082 | 0.027182 | -0.013591 | 0.025449 | -0.011939 | 0.023285 | -0.007289 | 0.047734 | 0.016069 | 0.045300 | 48.511 | Yes |
| rs11079784 | 17 | 45702280 | C/T | -0.052492 | 0.010044 | 0.013564 | 0.020380 | 0.023454 | 0.019037 | -0.009041 | 0.017473 | -0.039538 | 0.034832 | 0.031778 | 0.033183 | 27.313 | No |
| rs77542162 | 17 | 67081278 | G/A | 0.188305 | 0.033340 | 0.001264 | 0.065288 | -0.027366 | 0.062250 | -0.011960 | 0.055689 | 0.025164 | 0.113068 | 0.049624 | 0.110052 | 31.900 | Yes |
| rs11668477 | 19 | 11195030 | G/A | -0.152014 | 0.012327 | -0.013635 | 0.024729 | 0.034372 | 0.023169 | -0.018300 | 0.021439 | 0.076698 | 0.043875 | -0.042876 | 0.041193 | 152.073 | Yes |
| rs2738447 | 19 | 11227480 | C/A | 0.063867 | 0.010708 | -0.008607 | 0.021704 | 0.006983 | 0.019826 | -0.033902 | 0.018789 | 0.082859 | 0.038175 | -0.010102 | 0.034877 | 35.574 | Yes |
| rs56255430 | 19 | 19477877 | C/A | -0.138186 | 0.018357 | 0.012213 | 0.037110 | 0.013793 | 0.034439 | -0.042983 | 0.032257 | -0.057278 | 0.065224 | 0.136607 | 0.060241 | 56.666 | Yes |
| rs2651106 | 19 | 35440959 | G/A | -0.055104 | 0.011513 | 0.068019 | 0.023351 | 0.038334 | 0.021359 | 0.024388 | 0.019950 | -0.044043 | 0.040192 | 0.022204 | 0.037110 | 22.908 | No |
| rs2965157 | 19 | 45176340 | C/T | -0.260131 | 0.029112 | -0.030956 | 0.058931 | -0.012280 | 0.054277 | 0.024042 | 0.049956 | 0.031051 | 0.100157 | -0.078849 | 0.088438 | 79.844 | Yes |
| rs2927437 | 19 | 45241638 | G/A | -0.059587 | 0.012764 | 0.029905 | 0.025359 | -0.041283 | 0.023677 | 0.024428 | 0.022073 | -0.041397 | 0.043331 | -0.002582 | 0.040711 | 21.794 | No |
| rs4803759 | 19 | 45327459 | C/T | 0.098003 | 0.011487 | 0.000575 | 0.023200 | -0.002352 | 0.021168 | -0.025404 | 0.020025 | 0.042720 | 0.039936 | 0.008249 | 0.036714 | 72.789 | Yes |
| rs394353 | 19 | 45367473 | G/A | 0.075982 | 0.010782 | -0.054851 | 0.021626 | -0.017648 | 0.019643 | -0.019168 | 0.018890 | 0.013436 | 0.037652 | 0.008654 | 0.034097 | 49.662 | Yes |
| rs429358 | 19 | 45411941 | C/T | 0.249871 | 0.013850 | 0.043345 | 0.028136 | -0.020927 | 0.026218 | -0.040378 | 0.023802 | 0.018841 | 0.049059 | 0.041341 | 0.045283 | 325.486 | Yes |
| rs7412 | 19 | 45412079 | T/C | -0.594515 | 0.018296 | -0.005659 | 0.037737 | -0.045700 | 0.034978 | 0.016012 | 0.031536 | -0.097622 | 0.063233 | 0.048951 | 0.059075 | 1055.877 | Yes |
| rs2207132 | 20 | 39142516 | A/G | 0.190220 | 0.027171 | -0.131188 | 0.053917 | 0.040206 | 0.051595 | -0.054223 | 0.047187 | -0.027036 | 0.093539 | 0.133356 | 0.087464 | 49.012 | Yes |

**Table S631:** Non-HDL cholesterol $\rightarrow$ Eczema (37 SNPs, 24 at the stricter selection threshold)

| | | | | Exposure | | | | | | Outcome | | | | | | | |
|---|---|---|---|---|---|---|---|---|---|---|---|---|---|---|---|---|---|
| SNP | Chr | Position (bp) | EA/OA | $\hat{\gamma}_o$ | SE | $\hat{\gamma}_f$ | SE | $\hat{\gamma}_m$ | SE | $\hat{\beta}_o$ | SE | $\hat{\beta}_f$ | SE | $\hat{\beta}_m$ | SE | $F$ | Strict |
| rs77054090 | 1 | 30757968 | A/G | -0.124099 | 0.026277 | 0.190887 | 0.052958 | 0.035355 | 0.048820 | 0.000431 | 0.004760 | 0.002770 | 0.009576 | 0.000549 | 0.008877 | 22.304 | No |
| rs11591147 | 1 | 55505647 | T/G | -0.534955 | 0.038307 | 0.091616 | 0.080604 | 0.000843 | 0.076843 | -0.005766 | 0.006971 | 0.009952 | 0.014345 | -0.004177 | 0.013652 | 195.020 | Yes |
| rs12740374 | 1 | 109817590 | T/G | -0.151554 | 0.012005 | -0.045952 | 0.024528 | 0.009833 | 0.023050 | 0.000257 | 0.002186 | -0.005518 | 0.004432 | 0.006000 | 0.004168 | 159.371 | Yes |
| rs557933 | 1 | 234853268 | C/A | 0.062241 | 0.010750 | -0.020164 | 0.021865 | -0.011960 | 0.019857 | -0.000936 | 0.001971 | 0.003010 | 0.003956 | -0.003610 | 0.003578 | 33.522 | Yes |
| rs693 | 2 | 21232195 | A/G | 0.107605 | 0.010096 | -0.001668 | 0.020458 | -0.000595 | 0.019091 | -0.001172 | 0.001834 | 0.007566 | 0.003697 | -0.006013 | 0.003437 | 113.597 | Yes |
| rs1260326 | 2 | 27730940 | C/T | -0.051151 | 0.010288 | -0.025181 | 0.020881 | 0.013902 | 0.019475 | -0.000148 | 0.001874 | 0.001209 | 0.003767 | -0.001802 | 0.003499 | 24.720 | No |
| rs41360247 | 2 | 44073656 | C/T | -0.118726 | 0.020727 | -0.065850 | 0.042640 | 0.031619 | 0.040045 | 0.001027 | 0.003761 | -0.006003 | 0.007740 | 0.004380 | 0.007218 | 32.811 | Yes |
| rs2430386 | 2 | 63178111 | T/C | 0.053393 | 0.010623 | -0.059297 | 0.021467 | -0.003979 | 0.019631 | -0.000911 | 0.001951 | 0.000319 | 0.003901 | 0.000855 | 0.003550 | 25.262 | No |
| rs1020526 | 4 | 66202712 | C/T | 0.051396 | 0.010676 | -0.046239 | 0.021244 | -0.045896 | 0.019444 | 0.000076 | 0.001964 | -0.005575 | 0.003853 | 0.003973 | 0.003510 | 23.176 | No |
| rs12916 | 5 | 74656539 | C/T | 0.086763 | 0.010336 | -0.008921 | 0.020842 | -0.000029 | 0.019493 | -0.001432 | 0.001883 | 0.005248 | 0.003756 | -0.003879 | 0.003503 | 70.463 | Yes |
| rs11134525 | 5 | 156480648 | T/A | 0.082328 | 0.011024 | -0.081562 | 0.022290 | 0.007726 | 0.020399 | 0.003608 | 0.002016 | -0.006230 | 0.004035 | -0.001099 | 0.003672 | 55.772 | Yes |
| rs2040748 | 6 | 31243785 | T/G | 0.073502 | 0.012859 | -0.009288 | 0.026129 | -0.071525 | 0.024088 | -0.001176 | 0.002351 | -0.005967 | 0.004734 | 0.004392 | 0.004341 | 32.673 | Yes |
| rs11753995 | 6 | 160575366 | A/G | 0.073938 | 0.013737 | -0.025252 | 0.027847 | -0.024202 | 0.025657 | -0.002127 | 0.002505 | 0.007025 | 0.005073 | -0.003233 | 0.004636 | 28.970 | No |
| rs74617384 | 6 | 160997118 | T/A | 0.136090 | 0.018381 | 0.015448 | 0.036804 | -0.025823 | 0.034342 | 0.001793 | 0.003344 | -0.013386 | 0.006689 | 0.008767 | 0.006196 | 54.817 | Yes |
| rs983309 | 8 | 9177732 | G/T | 0.071566 | 0.015571 | -0.019011 | 0.031384 | -0.031486 | 0.029483 | 0.001283 | 0.002839 | 0.007533 | 0.005710 | -0.010604 | 0.005342 | 21.124 | No |
| rs2081687 | 8 | 59388565 | C/T | -0.061182 | 0.010721 | 0.050694 | 0.021659 | -0.008044 | 0.020175 | 0.002610 | 0.001949 | -0.004266 | 0.003915 | 0.000109 | 0.003650 | 32.567 | Yes |
| rs6982502 | 8 | 126479362 | T/C | -0.082872 | 0.010056 | 0.052132 | 0.020560 | -0.039720 | 0.019211 | -0.004111 | 0.001830 | 0.004286 | 0.003721 | 0.004359 | 0.003460 | 67.915 | Yes |
| rs2254819 | 9 | 107666414 | C/T | -0.052062 | 0.010073 | 0.063226 | 0.020432 | -0.006976 | 0.018916 | 0.000332 | 0.001832 | 0.004179 | 0.003683 | -0.004573 | 0.003403 | 26.713 | No |
| rs635634 | 9 | 136155000 | T/C | 0.099374 | 0.013039 | -0.022427 | 0.026373 | -0.010540 | 0.024736 | -0.001569 | 0.002368 | 0.000103 | 0.004751 | 0.002649 | 0.004448 | 58.084 | Yes |

**Table S631:** Non-HDL cholesterol $\rightarrow$ Eczema (37 SNPs, 24 at the stricter selection threshold) (continued)

| | | | | Exposure | | | | | | Outcome | | | | | | | |
| --- | --- | --- | --- | --- | --- | --- | --- | --- | --- | --- | --- | --- | --- | --- | --- | --- | --- |
| SNP | Chr | Position (bp) | EA/OA | $\hat{\gamma}_o$ | SE | $\hat{\gamma}_f$ | SE | $\hat{\gamma}_m$ | SE | $\hat{\beta}_o$ | SE | $\hat{\beta}_f$ | SE | $\hat{\beta}_m$ | SE | $F$ | Strict |
| rs174535 | 11 | 61551356 | C/T | -0.048767 | 0.010563 | -0.018356 | 0.021287 | 0.031691 | 0.019802 | -0.002585 | 0.001920 | 0.004429 | 0.003854 | 0.001245 | 0.003569 | 21.315 | No |
| rs11604424 | 11 | 116651115 | T/C | -0.083335 | 0.012959 | 0.031092 | 0.026308 | -0.003560 | 0.024222 | 0.001430 | 0.002373 | 0.003815 | 0.004785 | -0.004183 | 0.004388 | 41.353 | Yes |
| rs73632737 | 11 | 126226775 | C/G | 0.092602 | 0.019340 | -0.010246 | 0.037957 | -0.028165 | 0.035560 | 0.003631 | 0.003515 | -0.004445 | 0.006869 | -0.001516 | 0.006410 | 22.926 | No |
| rs11158871 | 14 | 71091142 | T/C | -0.054319 | 0.011401 | 0.032524 | 0.023076 | 0.036829 | 0.020930 | 0.000287 | 0.002088 | -0.003404 | 0.004177 | 0.003427 | 0.003775 | 22.700 | No |
| rs2287997 | 16 | 72140553 | A/G | 0.092781 | 0.013321 | -0.033082 | 0.027182 | -0.013591 | 0.025449 | -0.003376 | 0.002439 | 0.001169 | 0.004919 | 0.004652 | 0.004579 | 48.511 | Yes |
| rs11079784 | 17 | 45702280 | C/T | -0.052492 | 0.010044 | 0.013564 | 0.020380 | 0.023454 | 0.019037 | 0.000761 | 0.001824 | 0.003483 | 0.003653 | -0.005082 | 0.003410 | 27.313 | No |
| rs77542162 | 17 | 67081278 | G/A | 0.188305 | 0.033340 | 0.001264 | 0.065288 | -0.027366 | 0.062250 | 0.000156 | 0.005999 | 0.003433 | 0.011816 | -0.003458 | 0.011228 | 31.900 | Yes |
| rs11668477 | 19 | 11195030 | G/A | -0.152014 | 0.012327 | -0.013635 | 0.024729 | 0.034372 | 0.023169 | -0.000718 | 0.002239 | 0.000600 | 0.004493 | 0.001184 | 0.004201 | 152.073 | Yes |
| rs2738447 | 19 | 11227480 | C/A | 0.063867 | 0.010708 | -0.008607 | 0.021704 | 0.006983 | 0.019826 | -0.000772 | 0.001966 | 0.000518 | 0.003924 | 0.000120 | 0.003566 | 35.574 | Yes |
| rs56255430 | 19 | 19477877 | C/A | -0.138186 | 0.018357 | 0.012213 | 0.037110 | 0.013793 | 0.034439 | 0.002221 | 0.003335 | -0.009162 | 0.006694 | 0.005454 | 0.006192 | 56.666 | Yes |
| rs2651106 | 19 | 35440959 | G/A | -0.055104 | 0.011513 | 0.068019 | 0.023351 | 0.038334 | 0.021359 | 0.001678 | 0.002116 | 0.004872 | 0.004252 | -0.008242 | 0.003859 | 22.908 | No |
| rs2965157 | 19 | 45176340 | C/T | -0.260131 | 0.029112 | -0.030956 | 0.058931 | -0.012280 | 0.054277 | 0.000293 | 0.005315 | -0.004226 | 0.010743 | 0.001491 | 0.009872 | 79.844 | Yes |
| rs2927437 | 19 | 45241638 | G/A | -0.059587 | 0.012764 | 0.029905 | 0.025359 | -0.041283 | 0.023677 | 0.002976 | 0.002326 | 0.003723 | 0.004594 | -0.009251 | 0.004292 | 21.794 | No |
| rs4803759 | 19 | 45327459 | C/T | 0.098003 | 0.011487 | 0.000575 | 0.023200 | -0.002352 | 0.021168 | -0.000197 | 0.002104 | -0.000347 | 0.004199 | 0.001788 | 0.003818 | 72.789 | Yes |
| rs394353 | 19 | 45367473 | G/A | 0.075982 | 0.010782 | -0.054851 | 0.021626 | -0.017648 | 0.019643 | 0.000683 | 0.001980 | 0.003532 | 0.003940 | -0.003392 | 0.003555 | 49.662 | Yes |
| rs429358 | 19 | 45411941 | C/T | 0.249871 | 0.013850 | 0.043345 | 0.028136 | -0.020927 | 0.026218 | 0.001060 | 0.002526 | -0.000896 | 0.005114 | -0.002746 | 0.004735 | 325.486 | Yes |
| rs7412 | 19 | 45412079 | T/C | -0.594515 | 0.018296 | -0.005659 | 0.037737 | -0.045700 | 0.034978 | 0.001280 | 0.003338 | -0.003149 | 0.006884 | 0.002881 | 0.006348 | 1055.877 | Yes |
| rs2207132 | 20 | 39142516 | A/G | 0.190220 | 0.027171 | -0.131188 | 0.053917 | 0.040206 | 0.051595 | -0.000238 | 0.004961 | -0.004121 | 0.009777 | 0.003345 | 0.009418 | 49.012 | Yes |

**Table S632:** Non-HDL cholesterol → Educational attainment (37 SNPs, 24 at the stricter selection threshold)

| | | | | Exposure | | | | | | Outcome | | | | | | | |
|---|---|---|---|---|---|---|---|---|---|---|---|---|---|---|---|---|---|
| SNP | Chr | Position (bp) | EA/OA | $\hat{\gamma}_o$ | SE | $\hat{\gamma}_f$ | SE | $\hat{\gamma}_m$ | SE | $\hat{\beta}_o$ | SE | $\hat{\beta}_f$ | SE | $\hat{\beta}_m$ | SE | $F$ | Strict |
| rs77054090 | 1 | 30757968 | A/G | -0.124099 | 0.026277 | 0.190887 | 0.052958 | 0.035355 | 0.048820 | 0.062013 | 0.023731 | -0.037883 | 0.047405 | -0.076441 | 0.043861 | 22.304 | No |
| rs11591147 | 1 | 55505647 | T/G | -0.534955 | 0.038307 | 0.091616 | 0.080604 | 0.000843 | 0.076843 | -0.021956 | 0.034733 | -0.018725 | 0.072237 | 0.060165 | 0.068819 | 195.020 | Yes |
| rs12740374 | 1 | 109817590 | T/G | -0.151554 | 0.012005 | -0.045952 | 0.024528 | 0.009833 | 0.023050 | 0.000330 | 0.010864 | -0.011545 | 0.021907 | 0.019117 | 0.020633 | 159.371 | Yes |
| rs557933 | 1 | 234853268 | C/A | 0.062241 | 0.010750 | -0.020164 | 0.021865 | -0.011960 | 0.019857 | -0.006602 | 0.009619 | 0.011155 | 0.019460 | -0.000955 | 0.017699 | 33.522 | Yes |
| rs693 | 2 | 21232195 | A/G | 0.107605 | 0.010096 | -0.001668 | 0.020458 | -0.000595 | 0.019091 | 0.003476 | 0.009122 | -0.003741 | 0.018290 | 0.010015 | 0.017057 | 113.597 | Yes |
| rs1260326 | 2 | 27730940 | C/T | -0.051151 | 0.010288 | -0.025181 | 0.020881 | 0.013902 | 0.019475 | -0.019249 | 0.009308 | 0.016688 | 0.018627 | 0.015989 | 0.017354 | 24.720 | No |
| rs41360247 | 2 | 44073656 | C/T | -0.118726 | 0.020727 | -0.065850 | 0.042640 | 0.031619 | 0.040045 | 0.018387 | 0.018704 | -0.023727 | 0.038031 | -0.014970 | 0.035529 | 32.811 | Yes |
| rs2430386 | 2 | 63178111 | T/C | 0.053393 | 0.010623 | -0.059297 | 0.021467 | -0.003979 | 0.019631 | 0.000053 | 0.009504 | -0.000850 | 0.019121 | 0.018227 | 0.017544 | 25.262 | No |
| rs1020526 | 4 | 66202712 | C/T | 0.051396 | 0.010676 | -0.046239 | 0.021244 | -0.045896 | 0.019444 | 0.003174 | 0.009570 | -0.018373 | 0.018876 | 0.001540 | 0.017343 | 23.176 | No |
| rs12916 | 5 | 74656539 | C/T | 0.086763 | 0.010336 | -0.008921 | 0.020842 | -0.000029 | 0.019493 | 0.019954 | 0.009335 | -0.023229 | 0.018606 | -0.006323 | 0.017408 | 70.463 | Yes |
| rs11134525 | 5 | 156480648 | T/A | 0.082328 | 0.011024 | -0.081562 | 0.022290 | 0.007726 | 0.020399 | -0.015253 | 0.009872 | 0.000889 | 0.019801 | 0.033933 | 0.018166 | 55.772 | Yes |
| rs2040748 | 6 | 31243785 | T/G | 0.073502 | 0.012859 | -0.009288 | 0.026129 | -0.071525 | 0.024088 | -0.008280 | 0.011562 | 0.004166 | 0.023299 | 0.002087 | 0.021539 | 32.673 | Yes |
| rs11753995 | 6 | 160575366 | A/G | 0.073938 | 0.013737 | -0.025252 | 0.027847 | -0.024202 | 0.025657 | -0.017319 | 0.012330 | 0.021538 | 0.024775 | 0.016894 | 0.022889 | 28.970 | No |
| rs74617384 | 6 | 160997118 | T/A | 0.136090 | 0.018381 | 0.015448 | 0.036804 | -0.025823 | 0.034342 | -0.018952 | 0.016626 | 0.019500 | 0.032998 | 0.018998 | 0.030790 | 54.817 | Yes |
| rs983309 | 8 | 9177732 | G/T | 0.071566 | 0.015571 | -0.019011 | 0.031384 | -0.031486 | 0.029483 | -0.005834 | 0.014031 | 0.024159 | 0.028037 | -0.017714 | 0.026361 | 21.124 | No |
| rs2081687 | 8 | 59388565 | C/T | -0.061182 | 0.010721 | 0.050694 | 0.021659 | -0.008044 | 0.020175 | 0.005742 | 0.009675 | -0.012594 | 0.019349 | 0.005767 | 0.018060 | 32.567 | Yes |
| rs6982502 | 8 | 126479362 | T/C | -0.082872 | 0.010056 | 0.052132 | 0.020560 | -0.039720 | 0.019211 | -0.008238 | 0.009068 | 0.012161 | 0.018284 | 0.006449 | 0.017111 | 67.915 | Yes |
| rs2254819 | 9 | 107666414 | C/T | -0.052062 | 0.010073 | 0.063226 | 0.020432 | -0.006976 | 0.018916 | 0.008494 | 0.009090 | 0.005313 | 0.018219 | -0.018191 | 0.016908 | 26.713 | No |
| rs635634 | 9 | 136155000 | T/C | 0.099374 | 0.013039 | -0.022427 | 0.026373 | -0.010540 | 0.024736 | 0.004454 | 0.011794 | -0.027909 | 0.023530 | 0.004641 | 0.022123 | 58.084 | Yes |

**Table S632:** Non-HDL cholesterol → Educational attainment (37 SNPs, 24 at the stricter selection threshold) (continued)

| | | | | Exposure | | | | | | Outcome | | | | | | | |
|---|---|---|---|---|---|---|---|---|---|---|---|---|---|---|---|---|---|
| SNP | Chr | Position (bp) | EA/OA | $\hat{\gamma}_o$ | SE | $\hat{\gamma}_f$ | SE | $\hat{\gamma}_m$ | SE | $\hat{\beta}_o$ | SE | $\hat{\beta}_f$ | SE | $\hat{\beta}_m$ | SE | $F$ | Strict |
| rs174535 | 11 | 61551356 | C/T | -0.048767 | 0.010563 | -0.018356 | 0.021287 | 0.031691 | 0.019802 | 0.012808 | 0.009556 | -0.050159 | 0.019062 | 0.026335 | 0.017740 | 21.315 | No |
| rs11604424 | 11 | 116651115 | T/C | -0.083335 | 0.012959 | 0.031092 | 0.026308 | -0.003560 | 0.024222 | -0.008433 | 0.011646 | -0.002538 | 0.023585 | 0.017855 | 0.021718 | 41.353 | Yes |
| rs73632737 | 11 | 126226775 | C/G | 0.092602 | 0.019340 | -0.010246 | 0.037957 | -0.028165 | 0.035560 | -0.013852 | 0.017473 | -0.005898 | 0.034000 | 0.046657 | 0.031842 | 22.926 | No |
| rs11158871 | 14 | 71091142 | T/C | -0.054319 | 0.011401 | 0.032524 | 0.023076 | 0.036829 | 0.020930 | -0.009697 | 0.010217 | 0.044052 | 0.020553 | -0.026124 | 0.018690 | 22.700 | No |
| rs2287997 | 16 | 72140553 | A/G | 0.092781 | 0.013321 | -0.033082 | 0.027182 | -0.013591 | 0.025449 | -0.011539 | 0.011974 | 0.007839 | 0.024129 | -0.003464 | 0.022586 | 48.511 | Yes |
| rs11079784 | 17 | 45702280 | C/T | -0.052492 | 0.010044 | 0.013564 | 0.020380 | 0.023454 | 0.019037 | 0.002558 | 0.009054 | 0.005208 | 0.018168 | -0.009890 | 0.016998 | 27.313 | No |
| rs77542162 | 17 | 67081278 | G/A | 0.188305 | 0.033340 | 0.001264 | 0.065288 | -0.027366 | 0.062250 | -0.005778 | 0.029797 | 0.150497 | 0.058083 | -0.124252 | 0.055707 | 31.900 | Yes |
| rs11668477 | 19 | 11195030 | G/A | -0.152014 | 0.012327 | -0.013635 | 0.024729 | 0.034372 | 0.023169 | -0.015203 | 0.011125 | 0.033090 | 0.022151 | -0.016273 | 0.020811 | 152.073 | Yes |
| rs2738447 | 19 | 11227480 | C/A | 0.063867 | 0.010708 | -0.008607 | 0.021704 | 0.006983 | 0.019826 | -0.005607 | 0.009590 | 0.013298 | 0.019302 | 0.004378 | 0.017681 | 35.574 | Yes |
| rs56255430 | 19 | 19477877 | C/A | -0.138186 | 0.018357 | 0.012213 | 0.037110 | 0.013793 | 0.034439 | -0.026574 | 0.016545 | 0.046558 | 0.033301 | -0.021012 | 0.030962 | 56.666 | Yes |
| rs2651106 | 19 | 35440959 | G/A | -0.055104 | 0.011513 | 0.068019 | 0.023351 | 0.038334 | 0.021359 | 0.003029 | 0.010306 | 0.020789 | 0.020757 | -0.029016 | 0.018998 | 22.908 | No |
| rs2965157 | 19 | 45176340 | C/T | -0.260131 | 0.029112 | -0.030956 | 0.058931 | -0.012280 | 0.054277 | 0.020433 | 0.026327 | -0.070570 | 0.053173 | 0.020409 | 0.048845 | 79.844 | Yes |
| rs2927437 | 19 | 45241638 | G/A | -0.059587 | 0.012764 | 0.029905 | 0.025359 | -0.041283 | 0.023677 | 0.000290 | 0.011541 | -0.012698 | 0.022733 | 0.008177 | 0.021278 | 21.794 | No |
| rs4803759 | 19 | 45327459 | C/T | 0.098003 | 0.011487 | 0.000575 | 0.023200 | -0.002352 | 0.021168 | 0.004331 | 0.010296 | 0.005331 | 0.020644 | -0.017718 | 0.018893 | 72.789 | Yes |
| rs394353 | 19 | 45367473 | G/A | 0.075982 | 0.010782 | -0.054851 | 0.021626 | -0.017648 | 0.019643 | 0.008883 | 0.009648 | 0.000104 | 0.019198 | -0.008531 | 0.017496 | 49.662 | Yes |
| rs429358 | 19 | 45411941 | C/T | 0.249871 | 0.013850 | 0.043345 | 0.028136 | -0.020927 | 0.026218 | 0.011563 | 0.012560 | -0.004682 | 0.025243 | -0.012460 | 0.023577 | 325.486 | Yes |
| rs7412 | 19 | 45412079 | T/C | -0.594515 | 0.018296 | -0.005659 | 0.037737 | -0.045700 | 0.034978 | 0.009191 | 0.016550 | -0.023301 | 0.033644 | -0.011196 | 0.031301 | 1055.877 | Yes |
| rs2207132 | 20 | 39142516 | A/G | 0.190220 | 0.027171 | -0.131188 | 0.053917 | 0.040206 | 0.051595 | 0.014924 | 0.024596 | 0.020433 | 0.048152 | -0.057023 | 0.046456 | 49.012 | Yes |

**Table S633:** Non-HDL cholesterol $\rightarrow$ Ever smoked (37 SNPs, 24 at the stricter selection threshold)

| | | | | Exposure | | | | | | Outcome | | | | | | | |
| --- | --- | --- | --- | --- | --- | --- | --- | --- | --- | --- | --- | --- | --- | --- | --- | --- | --- |
| SNP | Chr | Position (bp) | EA/OA | $\hat{\gamma}_o$ | SE | $\hat{\gamma}_f$ | SE | $\hat{\gamma}_m$ | SE | $\hat{\beta}_o$ | SE | $\hat{\beta}_f$ | SE | $\hat{\beta}_m$ | SE | $F$ | Strict |
| rs77054090 | 1 | 30757968 | A/G | -0.124099 | 0.026277 | 0.190887 | 0.052958 | 0.035355 | 0.048820 | 0.007032 | 0.012718 | 0.005737 | 0.025831 | -0.019934 | 0.023808 | 22.304 | No |
| rs11591147 | 1 | 55505647 | T/G | -0.534955 | 0.038307 | 0.091616 | 0.080604 | 0.000843 | 0.076843 | -0.030125 | 0.018600 | 0.061147 | 0.039202 | -0.011615 | 0.037297 | 195.020 | Yes |
| rs12740374 | 1 | 109817590 | T/G | -0.151554 | 0.012005 | -0.045952 | 0.024528 | 0.009833 | 0.023050 | 0.005532 | 0.005818 | -0.012449 | 0.011910 | 0.005985 | 0.011200 | 159.371 | Yes |
| rs557933 | 1 | 234853268 | C/A | 0.062241 | 0.010750 | -0.020164 | 0.021865 | -0.011960 | 0.019857 | -0.006267 | 0.005209 | 0.010677 | 0.010587 | 0.001400 | 0.009589 | 33.522 | Yes |
| rs693 | 2 | 21232195 | A/G | 0.107605 | 0.010096 | -0.001668 | 0.020458 | -0.000595 | 0.019091 | 0.000393 | 0.004878 | -0.006199 | 0.009939 | 0.001811 | 0.009261 | 113.597 | Yes |
| rs1260326 | 2 | 27730940 | C/T | -0.051151 | 0.010288 | -0.025181 | 0.020881 | 0.013902 | 0.019475 | -0.003623 | 0.004978 | 0.004343 | 0.010130 | 0.001828 | 0.009414 | 24.720 | No |
| rs41360247 | 2 | 44073656 | C/T | -0.118726 | 0.020727 | -0.065850 | 0.042640 | 0.031619 | 0.040045 | -0.019685 | 0.010002 | 0.033679 | 0.020795 | 0.004654 | 0.019343 | 32.811 | Yes |
| rs2430386 | 2 | 63178111 | T/C | 0.053393 | 0.010623 | -0.059297 | 0.021467 | -0.003979 | 0.019631 | -0.000678 | 0.005143 | -0.011020 | 0.010442 | 0.008860 | 0.009540 | 25.262 | No |
| rs1020526 | 4 | 66202712 | C/T | 0.051396 | 0.010676 | -0.046239 | 0.021244 | -0.045896 | 0.019444 | 0.013514 | 0.005174 | -0.025544 | 0.010314 | -0.005282 | 0.009423 | 23.176 | No |
| rs12916 | 5 | 74656539 | C/T | 0.086763 | 0.010336 | -0.008921 | 0.020842 | -0.000029 | 0.019493 | -0.007823 | 0.004998 | 0.000527 | 0.010127 | 0.011702 | 0.009462 | 70.463 | Yes |
| rs11134525 | 5 | 156480648 | T/A | 0.082328 | 0.011024 | -0.081562 | 0.022290 | 0.007726 | 0.020399 | 0.000963 | 0.005332 | 0.002439 | 0.010811 | -0.004047 | 0.009871 | 55.772 | Yes |
| rs2040748 | 6 | 31243785 | T/G | 0.073502 | 0.012859 | -0.009288 | 0.026129 | -0.071525 | 0.024088 | -0.007454 | 0.006224 | -0.007580 | 0.012695 | 0.024483 | 0.011698 | 32.673 | Yes |
| rs11753995 | 6 | 160575366 | A/G | 0.073938 | 0.013737 | -0.025252 | 0.027847 | -0.024202 | 0.025657 | 0.005902 | 0.006648 | -0.017111 | 0.013541 | 0.005476 | 0.012440 | 28.970 | No |
| rs74617384 | 6 | 160997118 | T/A | 0.136090 | 0.018381 | 0.015448 | 0.036804 | -0.025823 | 0.034342 | 0.005008 | 0.008888 | 0.004643 | 0.017905 | -0.014508 | 0.016677 | 54.817 | Yes |
| rs983309 | 8 | 9177732 | G/T | 0.071566 | 0.015571 | -0.019011 | 0.031384 | -0.031486 | 0.029483 | 0.005618 | 0.007509 | 0.003545 | 0.015213 | -0.020876 | 0.014273 | 21.124 | No |
| rs2081687 | 8 | 59388565 | C/T | -0.061182 | 0.010721 | 0.050694 | 0.021659 | -0.008044 | 0.020175 | -0.011622 | 0.005181 | 0.016888 | 0.010528 | 0.006563 | 0.009808 | 32.567 | Yes |
| rs6982502 | 8 | 126479362 | T/C | -0.082872 | 0.010056 | 0.052132 | 0.020560 | -0.039720 | 0.019211 | 0.011168 | 0.004857 | -0.013533 | 0.009945 | -0.008128 | 0.009285 | 67.915 | Yes |
| rs2254819 | 9 | 107666414 | C/T | -0.052062 | 0.010073 | 0.063226 | 0.020432 | -0.006976 | 0.018916 | -0.010097 | 0.004866 | 0.004520 | 0.009912 | 0.017646 | 0.009178 | 26.713 | No |
| rs635634 | 9 | 136155000 | T/C | 0.099374 | 0.013039 | -0.022427 | 0.026373 | -0.010540 | 0.024736 | 0.001993 | 0.006297 | -0.023591 | 0.012784 | 0.018475 | 0.011995 | 58.084 | Yes |

**Table S633:** Non-HDL cholesterol → Ever smoked (37 SNPs, 24 at the stricter selection threshold) (continued)

| | | | | Exposure | | | | | | Outcome | | | | | | | |
|---|---|---|---|---|---|---|---|---|---|---|---|---|---|---|---|---|---|
| SNP | Chr | Position (bp) | EA/OA | $\hat{\gamma}_o$ | SE | $\hat{\gamma}_f$ | SE | $\hat{\gamma}_m$ | SE | $\hat{\beta}_o$ | SE | $\hat{\beta}_f$ | SE | $\hat{\beta}_m$ | SE | $F$ | Strict |
| rs174535 | 11 | 61551356 | C/T | -0.048767 | 0.010563 | -0.018356 | 0.021287 | 0.031691 | 0.019802 | -0.011125 | 0.005112 | 0.020095 | 0.010344 | -0.000381 | 0.009603 | 21.315 | No |
| rs11604424 | 11 | 116651115 | T/C | -0.083335 | 0.012959 | 0.031092 | 0.026308 | -0.003560 | 0.024222 | 0.001889 | 0.006268 | -0.015733 | 0.012842 | 0.019979 | 0.011784 | 41.353 | Yes |
| rs73632737 | 11 | 126226775 | C/G | 0.092602 | 0.019340 | -0.010246 | 0.037957 | -0.028165 | 0.035560 | 0.006905 | 0.009341 | -0.021511 | 0.018431 | 0.005199 | 0.017242 | 22.926 | No |
| rs11158871 | 14 | 71091142 | T/C | -0.054319 | 0.011401 | 0.032524 | 0.023076 | 0.036829 | 0.020930 | -0.002463 | 0.005519 | -0.008830 | 0.011195 | 0.012580 | 0.010142 | 22.700 | No |
| rs2287997 | 16 | 72140553 | A/G | 0.092781 | 0.013321 | -0.033082 | 0.027182 | -0.013591 | 0.025449 | -0.009209 | 0.006441 | 0.029617 | 0.013166 | -0.005821 | 0.012283 | 48.511 | Yes |
| rs11079784 | 17 | 45702280 | C/T | -0.052492 | 0.010044 | 0.013564 | 0.020380 | 0.023454 | 0.019037 | -0.007185 | 0.004844 | 0.007690 | 0.009861 | 0.012008 | 0.009213 | 27.313 | No |
| rs77542162 | 17 | 67081278 | G/A | 0.188305 | 0.033340 | 0.001264 | 0.065288 | -0.027366 | 0.062250 | -0.027667 | 0.015919 | 0.074967 | 0.031667 | -0.006319 | 0.030226 | 31.900 | Yes |
| rs11668477 | 19 | 11195030 | G/A | -0.152014 | 0.012327 | -0.013635 | 0.024729 | 0.034372 | 0.023169 | 0.006905 | 0.005954 | -0.010878 | 0.012034 | -0.000236 | 0.011275 | 152.073 | Yes |
| rs2738447 | 19 | 11227480 | C/A | 0.063867 | 0.010708 | -0.008607 | 0.021704 | 0.006983 | 0.019826 | -0.002134 | 0.005188 | 0.010620 | 0.010533 | -0.006034 | 0.009612 | 35.574 | Yes |
| rs56255430 | 19 | 19477877 | C/A | -0.138186 | 0.018357 | 0.012213 | 0.037110 | 0.013793 | 0.034439 | -0.003676 | 0.008858 | 0.005359 | 0.018116 | 0.009110 | 0.016831 | 56.666 | Yes |
| rs2651106 | 19 | 35440959 | G/A | -0.055104 | 0.011513 | 0.068019 | 0.023351 | 0.038334 | 0.021359 | -0.002032 | 0.005568 | -0.006449 | 0.011326 | 0.010395 | 0.010317 | 22.908 | No |
| rs2965157 | 19 | 45176340 | C/T | -0.260131 | 0.029112 | -0.030956 | 0.058931 | -0.012280 | 0.054277 | -0.000923 | 0.014092 | 0.030158 | 0.028935 | -0.038778 | 0.026574 | 79.844 | Yes |
| rs2927437 | 19 | 45241638 | G/A | -0.059587 | 0.012764 | 0.029905 | 0.025359 | -0.041283 | 0.023677 | 0.010953 | 0.006169 | -0.022220 | 0.012350 | -0.002008 | 0.011541 | 21.794 | No |
| rs4803759 | 19 | 45327459 | C/T | 0.098003 | 0.011487 | 0.000575 | 0.023200 | -0.002352 | 0.021168 | -0.001966 | 0.005563 | 0.015643 | 0.011286 | -0.011885 | 0.010284 | 72.789 | Yes |
| rs394353 | 19 | 45367473 | G/A | 0.075982 | 0.010782 | -0.054851 | 0.021626 | -0.017648 | 0.019643 | 0.001036 | 0.005226 | 0.004000 | 0.010496 | -0.006077 | 0.009519 | 49.662 | Yes |
| rs429358 | 19 | 45411941 | C/T | 0.249871 | 0.013850 | 0.043345 | 0.028136 | -0.020927 | 0.026218 | 0.001134 | 0.006708 | -0.005747 | 0.013712 | 0.003626 | 0.012767 | 325.486 | Yes |
| rs7412 | 19 | 45412079 | T/C | -0.594515 | 0.018296 | -0.005659 | 0.037737 | -0.045700 | 0.034978 | -0.004305 | 0.008862 | 0.010572 | 0.018298 | -0.006682 | 0.016989 | 1055.877 | Yes |
| rs2207132 | 20 | 39142516 | A/G | 0.190220 | 0.027171 | -0.131188 | 0.053917 | 0.040206 | 0.051595 | 0.013518 | 0.013146 | -0.008119 | 0.026104 | -0.023669 | 0.025100 | 49.012 | Yes |

**Table S634:** Non-HDL cholesterol $\rightarrow$ Ever used cannabis (37 SNPs, 24 at the stricter selection threshold)

| | | | | Exposure | | | | | | Outcome | | | | | | | |
|---|---|---|---|---|---|---|---|---|---|---|---|---|---|---|---|---|---|
| SNP | Chr | Position (bp) | EA/OA | $\hat{\gamma}_o$ | SE | $\hat{\gamma}_f$ | SE | $\hat{\gamma}_m$ | SE | $\hat{\beta}_o$ | SE | $\hat{\beta}_f$ | SE | $\hat{\beta}_m$ | SE | $F$ | Strict |
| rs77054090 | 1 | 30757968 | A/G | -0.124099 | 0.026277 | 0.190887 | 0.052958 | 0.035355 | 0.048820 | -0.012391 | 0.017959 | 0.018792 | 0.036753 | 0.013062 | 0.034716 | 22.304 | No |
| rs11591147 | 1 | 55505647 | T/G | -0.534955 | 0.038307 | 0.091616 | 0.080604 | 0.000843 | 0.076843 | -0.031673 | 0.024453 | 0.052860 | 0.052337 | 0.005426 | 0.049644 | 195.020 | Yes |
| rs12740374 | 1 | 109817590 | T/G | -0.151554 | 0.012005 | -0.045952 | 0.024528 | 0.009833 | 0.023050 | 0.010180 | 0.008124 | -0.050239 | 0.016806 | 0.030940 | 0.016068 | 159.371 | Yes |
| rs557933 | 1 | 234853268 | C/A | 0.062241 | 0.010750 | -0.020164 | 0.021865 | -0.011960 | 0.019857 | 0.007193 | 0.007325 | -0.012072 | 0.014442 | -0.002576 | 0.013168 | 33.522 | Yes |
| rs693 | 2 | 21232195 | A/G | 0.107605 | 0.010096 | -0.001668 | 0.020458 | -0.000595 | 0.019091 | -0.002787 | 0.006772 | 0.005551 | 0.013725 | 0.002453 | 0.012866 | 113.597 | Yes |
| rs1260326 | 2 | 27730940 | C/T | -0.051151 | 0.010288 | -0.025181 | 0.020881 | 0.013902 | 0.019475 | -0.000706 | 0.006887 | 0.008636 | 0.013963 | -0.009854 | 0.013028 | 24.720 | No |
| rs41360247 | 2 | 44073656 | C/T | -0.118726 | 0.020727 | -0.065850 | 0.042640 | 0.031619 | 0.040045 | -0.008167 | 0.013837 | 0.031285 | 0.028597 | -0.007585 | 0.027152 | 32.811 | Yes |
| rs2430386 | 2 | 63178111 | T/C | 0.053393 | 0.010623 | -0.059297 | 0.021467 | -0.003979 | 0.019631 | -0.000151 | 0.007256 | -0.017413 | 0.014370 | 0.016748 | 0.013132 | 25.262 | No |
| rs1020526 | 4 | 66202712 | C/T | 0.051396 | 0.010676 | -0.046239 | 0.021244 | -0.045896 | 0.019444 | 0.009618 | 0.007219 | -0.031543 | 0.014385 | 0.006863 | 0.013150 | 23.176 | No |
| rs12916 | 5 | 74656539 | C/T | 0.086763 | 0.010336 | -0.008921 | 0.020842 | -0.000029 | 0.019493 | 0.003329 | 0.007002 | 0.003318 | 0.013752 | -0.011587 | 0.012956 | 70.463 | Yes |
| rs11134525 | 5 | 156480648 | T/A | 0.082328 | 0.011024 | -0.081562 | 0.022290 | 0.007726 | 0.020399 | -0.006203 | 0.007491 | 0.019485 | 0.015163 | -0.005558 | 0.013814 | 55.772 | Yes |
| rs2040748 | 6 | 31243785 | T/G | 0.073502 | 0.012859 | -0.009288 | 0.026129 | -0.071525 | 0.024088 | 0.012522 | 0.008759 | -0.016267 | 0.017611 | -0.003748 | 0.016296 | 32.673 | Yes |
| rs11753995 | 6 | 160575366 | A/G | 0.073938 | 0.013737 | -0.025252 | 0.027847 | -0.024202 | 0.025657 | 0.003526 | 0.009356 | -0.037605 | 0.018892 | 0.034241 | 0.017315 | 28.970 | No |
| rs74617384 | 6 | 160997118 | T/A | 0.136090 | 0.018381 | 0.015448 | 0.036804 | -0.025823 | 0.034342 | -0.006101 | 0.012489 | 0.000317 | 0.024183 | 0.003315 | 0.023209 | 54.817 | Yes |
| rs983309 | 8 | 9177732 | G/T | 0.071566 | 0.015571 | -0.019011 | 0.031384 | -0.031486 | 0.029483 | 0.009085 | 0.010365 | -0.019240 | 0.021105 | 0.004761 | 0.019863 | 21.124 | No |
| rs2081687 | 8 | 59388565 | C/T | -0.061182 | 0.010721 | 0.050694 | 0.021659 | -0.008044 | 0.020175 | -0.007171 | 0.007209 | -0.009622 | 0.014612 | 0.018837 | 0.013630 | 32.567 | Yes |
| rs6982502 | 8 | 126479362 | T/C | -0.082872 | 0.010056 | 0.052132 | 0.020560 | -0.039720 | 0.019211 | 0.012418 | 0.006785 | -0.039923 | 0.013940 | 0.018985 | 0.013116 | 67.915 | Yes |
| rs2254819 | 9 | 107666414 | C/T | -0.052062 | 0.010073 | 0.063226 | 0.020432 | -0.006976 | 0.018916 | -0.011265 | 0.006790 | 0.015993 | 0.013693 | 0.005867 | 0.012643 | 26.713 | No |
| rs635634 | 9 | 136155000 | T/C | 0.099374 | 0.013039 | -0.022427 | 0.026373 | -0.010540 | 0.024736 | -0.016446 | 0.008803 | 0.023197 | 0.017755 | 0.009925 | 0.016832 | 58.084 | Yes |

**Table S634:** Non-HDL cholesterol $\rightarrow$ Ever used cannabis (37 SNPs, 24 at the stricter selection threshold) (continued)

| | | | | Exposure | | | | | | Outcome | | | | | | | |
|---|---|---|---|---|---|---|---|---|---|---|---|---|---|---|---|---|---|
| SNP | Chr | Position (bp) | EA/OA | $\hat{\gamma}_o$ | SE | $\hat{\gamma}_f$ | SE | $\hat{\gamma}_m$ | SE | $\hat{\beta}_o$ | SE | $\hat{\beta}_f$ | SE | $\hat{\beta}_m$ | SE | $F$ | Strict |
| rs174535 | 11 | 61551356 | C/T | -0.048767 | 0.010563 | -0.018356 | 0.021287 | 0.031691 | 0.019802 | 0.005112 | 0.007215 | -0.006112 | 0.014313 | 0.000045 | 0.013325 | 21.315 | No |
| rs11604424 | 11 | 116651115 | T/C | -0.083335 | 0.012959 | 0.031092 | 0.026308 | -0.003560 | 0.024222 | 0.009633 | 0.008840 | -0.006357 | 0.018137 | -0.011982 | 0.016767 | 41.353 | Yes |
| rs73632737 | 11 | 126226775 | C/G | 0.092602 | 0.019340 | -0.010246 | 0.037957 | -0.028165 | 0.035560 | 0.016388 | 0.013128 | -0.028212 | 0.026018 | -0.002594 | 0.024273 | 22.926 | No |
| rs11158871 | 14 | 71091142 | T/C | -0.054319 | 0.011401 | 0.032524 | 0.023076 | 0.036829 | 0.020930 | -0.001731 | 0.007713 | -0.030228 | 0.015423 | 0.029501 | 0.014038 | 22.700 | No |
| rs2287997 | 16 | 72140553 | A/G | 0.092781 | 0.013321 | -0.033082 | 0.027182 | -0.013591 | 0.025449 | -0.017469 | 0.009082 | 0.016965 | 0.018681 | 0.018481 | 0.017727 | 48.511 | Yes |
| rs11079784 | 17 | 45702280 | C/T | -0.052492 | 0.010044 | 0.013564 | 0.020380 | 0.023454 | 0.019037 | -0.000889 | 0.006819 | 0.011405 | 0.013645 | -0.006784 | 0.013001 | 27.313 | No |
| rs77542162 | 17 | 67081278 | G/A | 0.188305 | 0.033340 | 0.001264 | 0.065288 | -0.027366 | 0.062250 | 0.010427 | 0.021740 | 0.023112 | 0.044490 | -0.023615 | 0.043125 | 31.900 | Yes |
| rs11668477 | 19 | 11195030 | G/A | -0.152014 | 0.012327 | -0.013635 | 0.024729 | 0.034372 | 0.023169 | -0.000324 | 0.008368 | 0.007031 | 0.017187 | 0.000529 | 0.016136 | 152.073 | Yes |
| rs2738447 | 19 | 11227480 | C/A | 0.063867 | 0.010708 | -0.008607 | 0.021704 | 0.006983 | 0.019826 | -0.013003 | 0.007323 | 0.020602 | 0.014944 | 0.005856 | 0.013666 | 35.574 | Yes |
| rs56255430 | 19 | 19477877 | C/A | -0.138186 | 0.018357 | 0.012213 | 0.037110 | 0.013793 | 0.034439 | -0.000846 | 0.012582 | -0.029703 | 0.025525 | 0.021097 | 0.023580 | 56.666 | Yes |
| rs2651106 | 19 | 35440959 | G/A | -0.055104 | 0.011513 | 0.068019 | 0.023351 | 0.038334 | 0.021359 | -0.005735 | 0.007778 | -0.003508 | 0.015737 | 0.011092 | 0.014538 | 22.908 | No |
| rs2965157 | 19 | 45176340 | C/T | -0.260131 | 0.029112 | -0.030956 | 0.058931 | -0.012280 | 0.054277 | 0.020182 | 0.019496 | 0.000399 | 0.039200 | -0.036746 | 0.034621 | 79.844 | Yes |
| rs2927437 | 19 | 45241638 | G/A | -0.059587 | 0.012764 | 0.029905 | 0.025359 | -0.041283 | 0.023677 | -0.004637 | 0.008614 | -0.014497 | 0.016970 | 0.021230 | 0.015939 | 21.794 | No |
| rs4803759 | 19 | 45327459 | C/T | 0.098003 | 0.011487 | 0.000575 | 0.023200 | -0.002352 | 0.021168 | 0.009952 | 0.007810 | -0.017895 | 0.015632 | -0.007462 | 0.014373 | 72.789 | Yes |
| rs394353 | 19 | 45367473 | G/A | 0.075982 | 0.010782 | -0.054851 | 0.021626 | -0.017648 | 0.019643 | -0.005226 | 0.007361 | 0.009725 | 0.014742 | -0.002513 | 0.013361 | 49.662 | Yes |
| rs429358 | 19 | 45411941 | C/T | 0.249871 | 0.013850 | 0.043345 | 0.028136 | -0.020927 | 0.026218 | -0.001235 | 0.009289 | 0.026187 | 0.019205 | -0.025273 | 0.017742 | 325.486 | Yes |
| rs7412 | 19 | 45412079 | T/C | -0.594515 | 0.018296 | -0.005659 | 0.037737 | -0.045700 | 0.034978 | -0.007858 | 0.012316 | 0.008736 | 0.024752 | 0.001703 | 0.023128 | 1055.877 | Yes |
| rs2207132 | 20 | 39142516 | A/G | 0.190220 | 0.027171 | -0.131188 | 0.053917 | 0.040206 | 0.051595 | 0.033340 | 0.018395 | -0.085514 | 0.036586 | 0.023786 | 0.034221 | 49.012 | Yes |

**Table S635:** Non-HDL cholesterol $\rightarrow$ $\text{FEV}_1$ (37 SNPs, 24 at the stricter selection threshold)

| | | | | Exposure | | | | | | Outcome | | | | | | | |
|---|---|---|---|---|---|---|---|---|---|---|---|---|---|---|---|---|---|
| SNP | Chr | Position (bp) | EA/OA | $\hat{\gamma}_o$ | SE | $\hat{\gamma}_f$ | SE | $\hat{\gamma}_m$ | SE | $\hat{\beta}_o$ | SE | $\hat{\beta}_f$ | SE | $\hat{\beta}_m$ | SE | $F$ | Strict |
| rs77054090 | 1 | 30757968 | A/G | -0.124099 | 0.026277 | 0.190887 | 0.052958 | 0.035355 | 0.048820 | 0.008726 | 0.024052 | -0.032172 | 0.048491 | 0.017233 | 0.044542 | 22.304 | No |
| rs11591147 | 1 | 55505647 | T/G | -0.534955 | 0.038307 | 0.091616 | 0.080604 | 0.000843 | 0.076843 | -0.016997 | 0.035175 | -0.269810 | 0.072574 | 0.292495 | 0.069409 | 195.020 | Yes |
| rs12740374 | 1 | 109817590 | T/G | -0.151554 | 0.012005 | -0.045952 | 0.024528 | 0.009833 | 0.023050 | -0.009056 | 0.010998 | 0.016538 | 0.022426 | -0.011742 | 0.021010 | 159.371 | Yes |
| rs557933 | 1 | 234853268 | C/A | 0.062241 | 0.010750 | -0.020164 | 0.021865 | -0.011960 | 0.019857 | 0.003069 | 0.009848 | 0.008825 | 0.019821 | -0.009776 | 0.017946 | 33.522 | Yes |
| rs693 | 2 | 21232195 | A/G | 0.107605 | 0.010096 | -0.001668 | 0.020458 | -0.000595 | 0.019091 | -0.000937 | 0.009204 | -0.016640 | 0.018559 | 0.020422 | 0.017269 | 113.597 | Yes |
| rs1260326 | 2 | 27730940 | C/T | -0.051151 | 0.010288 | -0.025181 | 0.020881 | 0.013902 | 0.019475 | 0.004747 | 0.009417 | -0.002462 | 0.018958 | -0.024385 | 0.017598 | 24.720 | No |
| rs41360247 | 2 | 44073656 | C/T | -0.118726 | 0.020727 | -0.065850 | 0.042640 | 0.031619 | 0.040045 | -0.006534 | 0.018837 | 0.007399 | 0.038595 | 0.000499 | 0.036040 | 32.811 | Yes |
| rs2430386 | 2 | 63178111 | T/C | 0.053393 | 0.010623 | -0.059297 | 0.021467 | -0.003979 | 0.019631 | -0.002523 | 0.009732 | 0.010506 | 0.019580 | -0.023591 | 0.017842 | 25.262 | No |
| rs1020526 | 4 | 66202712 | C/T | 0.051396 | 0.010676 | -0.046239 | 0.021244 | -0.045896 | 0.019444 | -0.000978 | 0.009780 | 0.012753 | 0.019266 | -0.019596 | 0.017592 | 23.176 | No |
| rs12916 | 5 | 74656539 | C/T | 0.086763 | 0.010336 | -0.008921 | 0.020842 | -0.000029 | 0.019493 | 0.013125 | 0.009451 | 0.006076 | 0.018939 | -0.023165 | 0.017684 | 70.463 | Yes |
| rs11134525 | 5 | 156480648 | T/A | 0.082328 | 0.011024 | -0.081562 | 0.022290 | 0.007726 | 0.020399 | 0.006603 | 0.010082 | 0.014121 | 0.020240 | -0.026816 | 0.018465 | 55.772 | Yes |
| rs2040748 | 6 | 31243785 | T/G | 0.073502 | 0.012859 | -0.009288 | 0.026129 | -0.071525 | 0.024088 | -0.010138 | 0.011772 | 0.058810 | 0.023742 | -0.010698 | 0.021850 | 32.673 | Yes |
| rs11753995 | 6 | 160575366 | A/G | 0.073938 | 0.013737 | -0.025252 | 0.027847 | -0.024202 | 0.025657 | -0.000893 | 0.012526 | -0.038020 | 0.025251 | 0.042878 | 0.023147 | 28.970 | No |
| rs74617384 | 6 | 160997118 | T/A | 0.136090 | 0.018381 | 0.015448 | 0.036804 | -0.025823 | 0.034342 | 0.004783 | 0.016731 | 0.023837 | 0.033507 | -0.030210 | 0.031212 | 54.817 | Yes |
| rs983309 | 8 | 9177732 | G/T | 0.071566 | 0.015571 | -0.019011 | 0.031384 | -0.031486 | 0.029483 | -0.031432 | 0.014195 | 0.026143 | 0.028383 | 0.038233 | 0.026635 | 21.124 | No |
| rs2081687 | 8 | 59388565 | C/T | -0.061182 | 0.010721 | 0.050694 | 0.021659 | -0.008044 | 0.020175 | -0.008403 | 0.009794 | 0.009427 | 0.019701 | -0.000344 | 0.018356 | 32.567 | Yes |
| rs6982502 | 8 | 126479362 | T/C | -0.082872 | 0.010056 | 0.052132 | 0.020560 | -0.039720 | 0.019211 | -0.004229 | 0.009190 | 0.028646 | 0.018609 | -0.020373 | 0.017343 | 67.915 | Yes |
| rs2254819 | 9 | 107666414 | C/T | -0.052062 | 0.010073 | 0.063226 | 0.020432 | -0.006976 | 0.018916 | -0.001844 | 0.009182 | -0.017637 | 0.018511 | 0.020383 | 0.017140 | 26.713 | No |
| rs635634 | 9 | 136155000 | T/C | 0.099374 | 0.013039 | -0.022427 | 0.026373 | -0.010540 | 0.024736 | -0.005673 | 0.011903 | -0.029605 | 0.023889 | 0.008036 | 0.022442 | 58.084 | Yes |

**Table S635:** Non-HDL cholesterol $\rightarrow$ $FEV_1$ (37 SNPs, 24 at the stricter selection threshold) (continued)

| | | | | Exposure | | | | | | Outcome | | | | | | | |
|---|---|---|---|---|---|---|---|---|---|---|---|---|---|---|---|---|---|
| SNP | Chr | Position (bp) | EA/OA | $\hat{\gamma}_o$ | SE | $\hat{\gamma}_f$ | SE | $\hat{\gamma}_m$ | SE | $\hat{\beta}_o$ | SE | $\hat{\beta}_f$ | SE | $\hat{\beta}_m$ | SE | $F$ | Strict |
| rs174535 | 11 | 61551356 | C/T | -0.048767 | 0.010563 | -0.018356 | 0.021287 | 0.031691 | 0.019802 | 0.000914 | 0.009674 | -0.008846 | 0.019372 | 0.007487 | 0.017991 | 21.315 | No |
| rs11604424 | 11 | 116651115 | T/C | -0.083335 | 0.012959 | 0.031092 | 0.026308 | -0.003560 | 0.024222 | 0.000997 | 0.011878 | -0.021224 | 0.024061 | 0.020345 | 0.022038 | 41.353 | Yes |
| rs73632737 | 11 | 126226775 | C/G | 0.092602 | 0.019340 | -0.010246 | 0.037957 | -0.028165 | 0.035560 | 0.009108 | 0.017634 | -0.068358 | 0.034401 | 0.036466 | 0.032204 | 22.926 | No |
| rs11158871 | 14 | 71091142 | T/C | -0.054319 | 0.011401 | 0.032524 | 0.023076 | 0.036829 | 0.020930 | -0.001658 | 0.010424 | 0.008893 | 0.020938 | 0.003720 | 0.018999 | 22.700 | No |
| rs2287997 | 16 | 72140553 | A/G | 0.092781 | 0.013321 | -0.033082 | 0.027182 | -0.013591 | 0.025449 | -0.018811 | 0.012183 | 0.024844 | 0.024650 | 0.001706 | 0.023028 | 48.511 | Yes |
| rs11079784 | 17 | 45702280 | C/T | -0.052492 | 0.010044 | 0.013564 | 0.020380 | 0.023454 | 0.019037 | 0.011018 | 0.009164 | 0.008934 | 0.018432 | -0.029210 | 0.017186 | 27.313 | No |
| rs77542162 | 17 | 67081278 | G/A | 0.188305 | 0.033340 | 0.001264 | 0.065288 | -0.027366 | 0.062250 | 0.020462 | 0.030106 | 0.024448 | 0.059343 | -0.034434 | 0.056525 | 31.900 | Yes |
| rs11668477 | 19 | 11195030 | G/A | -0.152014 | 0.012327 | -0.013635 | 0.024729 | 0.034372 | 0.023169 | -0.005550 | 0.011245 | 0.003190 | 0.022546 | -0.003281 | 0.021092 | 152.073 | Yes |
| rs2738447 | 19 | 11227480 | C/A | 0.063867 | 0.010708 | -0.008607 | 0.021704 | 0.006983 | 0.019826 | 0.011778 | 0.009831 | -0.038181 | 0.019743 | 0.012509 | 0.017972 | 35.574 | Yes |
| rs56255430 | 19 | 19477877 | C/A | -0.138186 | 0.018357 | 0.012213 | 0.037110 | 0.013793 | 0.034439 | -0.002318 | 0.016774 | -0.002547 | 0.033761 | 0.014930 | 0.031328 | 56.666 | Yes |
| rs2651106 | 19 | 35440959 | G/A | -0.055104 | 0.011513 | 0.068019 | 0.023351 | 0.038334 | 0.021359 | 0.011644 | 0.010510 | -0.030782 | 0.021257 | 0.003373 | 0.019355 | 22.908 | No |
| rs2965157 | 19 | 45176340 | C/T | -0.260131 | 0.029112 | -0.030956 | 0.058931 | -0.012280 | 0.054277 | 0.023237 | 0.026480 | -0.026942 | 0.054243 | -0.028251 | 0.049838 | 79.844 | Yes |
| rs2927437 | 19 | 45241638 | G/A | -0.059587 | 0.012764 | 0.029905 | 0.025359 | -0.041283 | 0.023677 | -0.004616 | 0.011646 | 0.005971 | 0.023020 | -0.000602 | 0.021465 | 21.794 | No |
| rs4803759 | 19 | 45327459 | C/T | 0.098003 | 0.011487 | 0.000575 | 0.023200 | -0.002352 | 0.021168 | 0.011879 | 0.010498 | -0.026987 | 0.021077 | 0.008306 | 0.019216 | 72.789 | Yes |
| rs394353 | 19 | 45367473 | G/A | 0.075982 | 0.010782 | -0.054851 | 0.021626 | -0.017648 | 0.019643 | -0.011841 | 0.009876 | 0.005622 | 0.019616 | 0.006879 | 0.017776 | 49.662 | Yes |
| rs429358 | 19 | 45411941 | C/T | 0.249871 | 0.013850 | 0.043345 | 0.028136 | -0.020927 | 0.026218 | -0.014864 | 0.012625 | 0.073489 | 0.025526 | -0.033232 | 0.023768 | 325.486 | Yes |
| rs7412 | 19 | 45412079 | T/C | -0.594515 | 0.018296 | -0.005659 | 0.037737 | -0.045700 | 0.034978 | 0.001245 | 0.016776 | -0.021843 | 0.034572 | 0.007394 | 0.032119 | 1055.877 | Yes |
| rs2207132 | 20 | 39142516 | A/G | 0.190220 | 0.027171 | -0.131188 | 0.053917 | 0.040206 | 0.051595 | 0.043416 | 0.024694 | -0.065421 | 0.048826 | 0.011745 | 0.047123 | 49.012 | Yes |

**Table S636:** Non-HDL cholesterol $\rightarrow$ Hay fever (37 SNPs, 24 at the stricter selection threshold)

| | | | | Exposure | | | | | | Outcome | | | | | | | |
|---|---|---|---|---|---|---|---|---|---|---|---|---|---|---|---|---|---|
| SNP | Chr | Position (bp) | EA/OA | $\hat{\gamma}_o$ | SE | $\hat{\gamma}_f$ | SE | $\hat{\gamma}_m$ | SE | $\hat{\beta}_o$ | SE | $\hat{\beta}_f$ | SE | $\hat{\beta}_m$ | SE | $F$ | Strict |
| rs77054090 | 1 | 30757968 | A/G | -0.124099 | 0.026277 | 0.190887 | 0.052958 | 0.035355 | 0.048820 | -0.000304 | 0.010451 | 0.002942 | 0.021247 | -0.001680 | 0.019547 | 22.304 | No |
| rs11591147 | 1 | 55505647 | T/G | -0.534955 | 0.038307 | 0.091616 | 0.080604 | 0.000843 | 0.076843 | -0.020303 | 0.015218 | 0.000116 | 0.032450 | 0.034774 | 0.030746 | 195.020 | Yes |
| rs12740374 | 1 | 109817590 | T/G | -0.151554 | 0.012005 | -0.045952 | 0.024528 | 0.009833 | 0.023050 | -0.000523 | 0.004741 | -0.003357 | 0.009809 | 0.006249 | 0.009287 | 159.371 | Yes |
| rs557933 | 1 | 234853268 | C/A | 0.062241 | 0.010750 | -0.020164 | 0.021865 | -0.011960 | 0.019857 | -0.002367 | 0.004286 | 0.011589 | 0.008829 | -0.006794 | 0.008053 | 33.522 | Yes |
| rs693 | 2 | 21232195 | A/G | 0.107605 | 0.010096 | -0.001668 | 0.020458 | -0.000595 | 0.019091 | 0.005807 | 0.003994 | -0.020086 | 0.008206 | 0.006545 | 0.007663 | 113.597 | Yes |
| rs1260326 | 2 | 27730940 | C/T | -0.051151 | 0.010288 | -0.025181 | 0.020881 | 0.013902 | 0.019475 | -0.004965 | 0.004077 | 0.009691 | 0.008385 | -0.002558 | 0.007802 | 24.720 | No |
| rs41360247 | 2 | 44073656 | C/T | -0.118726 | 0.020727 | -0.065850 | 0.042640 | 0.031619 | 0.040045 | 0.000065 | 0.008234 | 0.003111 | 0.017344 | -0.001401 | 0.016094 | 32.811 | Yes |
| rs2430386 | 2 | 63178111 | T/C | 0.053393 | 0.010623 | -0.059297 | 0.021467 | -0.003979 | 0.019631 | -0.000548 | 0.004231 | 0.000495 | 0.008692 | 0.001529 | 0.007971 | 25.262 | No |
| rs1020526 | 4 | 66202712 | C/T | 0.051396 | 0.010676 | -0.046239 | 0.021244 | -0.045896 | 0.019444 | 0.011751 | 0.004265 | -0.018202 | 0.008512 | -0.006521 | 0.007796 | 23.176 | No |
| rs12916 | 5 | 74656539 | C/T | 0.086763 | 0.010336 | -0.008921 | 0.020842 | -0.000029 | 0.019493 | 0.011056 | 0.004097 | -0.009791 | 0.008408 | -0.011973 | 0.007894 | 70.463 | Yes |
| rs11134525 | 5 | 156480648 | T/A | 0.082328 | 0.011024 | -0.081562 | 0.022290 | 0.007726 | 0.020399 | -0.000973 | 0.004395 | -0.004183 | 0.008984 | 0.004961 | 0.008255 | 55.772 | Yes |
| rs2040748 | 6 | 31243785 | T/G | 0.073502 | 0.012859 | -0.009288 | 0.026129 | -0.071525 | 0.024088 | -0.014613 | 0.005123 | 0.005619 | 0.010436 | 0.012778 | 0.009701 | 32.673 | Yes |
| rs11753995 | 6 | 160575366 | A/G | 0.073938 | 0.013737 | -0.025252 | 0.027847 | -0.024202 | 0.025657 | 0.005761 | 0.005476 | -0.012583 | 0.011224 | 0.003783 | 0.010366 | 28.970 | No |
| rs74617384 | 6 | 160997118 | T/A | 0.136090 | 0.018381 | 0.015448 | 0.036804 | -0.025823 | 0.034342 | 0.008507 | 0.007303 | -0.019218 | 0.014836 | 0.000723 | 0.013812 | 54.817 | Yes |
| rs983309 | 8 | 9177732 | G/T | 0.071566 | 0.015571 | -0.019011 | 0.031384 | -0.031486 | 0.029483 | 0.004869 | 0.006181 | -0.002031 | 0.012682 | -0.005214 | 0.011923 | 21.124 | No |
| rs2081687 | 8 | 59388565 | C/T | -0.061182 | 0.010721 | 0.050694 | 0.021659 | -0.008044 | 0.020175 | 0.004808 | 0.004239 | 0.007699 | 0.008772 | -0.016966 | 0.008228 | 32.567 | Yes |
| rs6982502 | 8 | 126479362 | T/C | -0.082872 | 0.010056 | 0.052132 | 0.020560 | -0.039720 | 0.019211 | 0.003608 | 0.003987 | 0.004438 | 0.008206 | -0.017839 | 0.007716 | 67.915 | Yes |
| rs2254819 | 9 | 107666414 | C/T | -0.052062 | 0.010073 | 0.063226 | 0.020432 | -0.006976 | 0.018916 | -0.002429 | 0.003993 | -0.005524 | 0.008206 | 0.010565 | 0.007620 | 26.713 | No |
| rs635634 | 9 | 136155000 | T/C | 0.099374 | 0.013039 | -0.022427 | 0.026373 | -0.010540 | 0.024736 | 0.000284 | 0.005150 | -0.000024 | 0.010561 | 0.011259 | 0.009967 | 58.084 | Yes |

**Table S636:** Non-HDL cholesterol → Hay fever (37 SNPs, 24 at the stricter selection threshold) (continued)

| | | | | Exposure | | | | | | Outcome | | | | | | | |
|---|---|---|---|---|---|---|---|---|---|---|---|---|---|---|---|---|---|
| SNP | Chr | Position (bp) | EA/OA | $\hat{\gamma}_o$ | SE | $\hat{\gamma}_f$ | SE | $\hat{\gamma}_m$ | SE | $\hat{\beta}_o$ | SE | $\hat{\beta}_f$ | SE | $\hat{\beta}_m$ | SE | $F$ | Strict |
| rs174535 | 11 | 61551356 | C/T | -0.048767 | 0.010563 | -0.018356 | 0.021287 | 0.031691 | 0.019802 | -0.007094 | 0.004186 | 0.015264 | 0.008508 | -0.007144 | 0.007895 | 21.315 | No |
| rs11604424 | 11 | 116651115 | T/C | -0.083335 | 0.012959 | 0.031092 | 0.026308 | -0.003560 | 0.024222 | -0.004843 | 0.005132 | -0.012668 | 0.010601 | 0.020374 | 0.009753 | 41.353 | Yes |
| rs73632737 | 11 | 126226775 | C/G | 0.092602 | 0.019340 | -0.010246 | 0.037957 | -0.028165 | 0.035560 | -0.015250 | 0.007683 | 0.016045 | 0.015376 | 0.009469 | 0.014383 | 22.926 | No |
| rs11158871 | 14 | 71091142 | T/C | -0.054319 | 0.011401 | 0.032524 | 0.023076 | 0.036829 | 0.020930 | 0.000485 | 0.004538 | -0.012310 | 0.009288 | 0.008752 | 0.008468 | 22.700 | No |
| rs2287997 | 16 | 72140553 | A/G | 0.092781 | 0.013321 | -0.033082 | 0.027182 | -0.013591 | 0.025449 | 0.010833 | 0.005308 | -0.008466 | 0.010963 | -0.015671 | 0.010272 | 48.511 | Yes |
| rs11079784 | 17 | 45702280 | C/T | -0.052492 | 0.010044 | 0.013564 | 0.020380 | 0.023454 | 0.019037 | 0.004629 | 0.003976 | -0.006546 | 0.008157 | -0.000098 | 0.007641 | 27.313 | No |
| rs77542162 | 17 | 67081278 | G/A | 0.188305 | 0.033340 | 0.001264 | 0.065288 | -0.027366 | 0.062250 | -0.006576 | 0.012929 | -0.026352 | 0.026255 | 0.039931 | 0.024931 | 31.900 | Yes |
| rs11668477 | 19 | 11195030 | G/A | -0.152014 | 0.012327 | -0.013635 | 0.024729 | 0.034372 | 0.023169 | 0.000435 | 0.004889 | 0.000369 | 0.009977 | -0.002210 | 0.009402 | 152.073 | Yes |
| rs2738447 | 19 | 11227480 | C/A | 0.063867 | 0.010708 | -0.008607 | 0.021704 | 0.006983 | 0.019826 | -0.001597 | 0.004274 | -0.003145 | 0.008773 | 0.006678 | 0.008029 | 35.574 | Yes |
| rs56255430 | 19 | 19477877 | C/A | -0.138186 | 0.018357 | 0.012213 | 0.037110 | 0.013793 | 0.034439 | 0.009042 | 0.007281 | 0.009084 | 0.015168 | -0.038395 | 0.014095 | 56.666 | Yes |
| rs2651106 | 19 | 35440959 | G/A | -0.055104 | 0.011513 | 0.068019 | 0.023351 | 0.038334 | 0.021359 | -0.000475 | 0.004582 | 0.000918 | 0.009353 | -0.001262 | 0.008552 | 22.908 | No |
| rs2965157 | 19 | 45176340 | C/T | -0.260131 | 0.029112 | -0.030956 | 0.058931 | -0.012280 | 0.054277 | 0.011486 | 0.011491 | -0.035711 | 0.023828 | 0.021576 | 0.021685 | 79.844 | Yes |
| rs2927437 | 19 | 45241638 | G/A | -0.059587 | 0.012764 | 0.029905 | 0.025359 | -0.041283 | 0.023677 | 0.011692 | 0.005054 | -0.000433 | 0.010228 | -0.023830 | 0.009591 | 21.794 | No |
| rs4803759 | 19 | 45327459 | C/T | 0.098003 | 0.011487 | 0.000575 | 0.023200 | -0.002352 | 0.021168 | -0.008729 | 0.004569 | 0.016212 | 0.009295 | 0.001736 | 0.008512 | 72.789 | Yes |
| rs394353 | 19 | 45367473 | G/A | 0.075982 | 0.010782 | -0.054851 | 0.021626 | -0.017648 | 0.019643 | 0.002718 | 0.004300 | -0.001875 | 0.008735 | -0.001857 | 0.007943 | 49.662 | Yes |
| rs429358 | 19 | 45411941 | C/T | 0.249871 | 0.013850 | 0.043345 | 0.028136 | -0.020927 | 0.026218 | -0.004073 | 0.005489 | -0.006016 | 0.011337 | 0.010531 | 0.010595 | 325.486 | Yes |
| rs7412 | 19 | 45412079 | T/C | -0.594515 | 0.018296 | -0.005659 | 0.037737 | -0.045700 | 0.034978 | 0.004906 | 0.007221 | -0.030256 | 0.015026 | 0.014770 | 0.013923 | 1055.877 | Yes |
| rs2207132 | 20 | 39142516 | A/G | 0.190220 | 0.027171 | -0.131188 | 0.053917 | 0.040206 | 0.051595 | -0.014054 | 0.010800 | 0.034060 | 0.021750 | -0.002145 | 0.020884 | 49.012 | Yes |

**Table S637:** Non-HDL cholesterol $\rightarrow$ HDL cholesterol (37 SNPs, 24 at the stricter selection threshold)

| | | | | Exposure | | | | | | Outcome | | | | | | | |
|---|---|---|---|---|---|---|---|---|---|---|---|---|---|---|---|---|---|
| SNP | Chr | Position (bp) | EA/OA | $\hat{\gamma}_o$ | SE | $\hat{\gamma}_f$ | SE | $\hat{\gamma}_m$ | SE | $\hat{\beta}_o$ | SE | $\hat{\beta}_f$ | SE | $\hat{\beta}_m$ | SE | $F$ | Strict |
| rs77054090 | 1 | 30757968 | A/G | -0.124099 | 0.026277 | 0.190887 | 0.052958 | 0.035355 | 0.048820 | -0.028146 | 0.027118 | 0.075180 | 0.054296 | -0.016610 | 0.050279 | 22.304 | No |
| rs11591147 | 1 | 55505647 | T/G | -0.534955 | 0.038307 | 0.091616 | 0.080604 | 0.000843 | 0.076843 | -0.061062 | 0.039652 | 0.147529 | 0.083835 | -0.032251 | 0.079587 | 195.020 | Yes |
| rs12740374 | 1 | 109817590 | T/G | -0.151554 | 0.012005 | -0.045952 | 0.024528 | 0.009833 | 0.023050 | 0.026168 | 0.012391 | -0.017525 | 0.025328 | 0.031769 | 0.023810 | 159.371 | Yes |
| rs557933 | 1 | 234853268 | C/A | 0.062241 | 0.010750 | -0.020164 | 0.021865 | -0.011960 | 0.019857 | 0.028616 | 0.011103 | -0.022062 | 0.022590 | 0.005457 | 0.020514 | 33.522 | Yes |
| rs693 | 2 | 21232195 | A/G | 0.107605 | 0.010096 | -0.001668 | 0.020458 | -0.000595 | 0.019091 | -0.044302 | 0.010414 | 0.041269 | 0.021153 | -0.003124 | 0.019763 | 113.597 | Yes |
| rs1260326 | 2 | 27730940 | C/T | -0.051151 | 0.010288 | -0.025181 | 0.020881 | 0.013902 | 0.019475 | 0.009791 | 0.010621 | 0.007694 | 0.021549 | -0.015102 | 0.020105 | 24.720 | No |
| rs41360247 | 2 | 44073656 | C/T | -0.118726 | 0.020727 | -0.065850 | 0.042640 | 0.031619 | 0.040045 | 0.001334 | 0.021304 | -0.086564 | 0.044000 | 0.069328 | 0.041298 | 32.811 | Yes |
| rs2430386 | 2 | 63178111 | T/C | 0.053393 | 0.010623 | -0.059297 | 0.021467 | -0.003979 | 0.019631 | 0.003203 | 0.010970 | -0.026122 | 0.022126 | 0.017090 | 0.020258 | 25.262 | No |
| rs1020526 | 4 | 66202712 | C/T | 0.051396 | 0.010676 | -0.046239 | 0.021244 | -0.045896 | 0.019444 | -0.006352 | 0.011014 | 0.003829 | 0.021917 | 0.013747 | 0.020029 | 23.176 | No |
| rs12916 | 5 | 74656539 | C/T | 0.086763 | 0.010336 | -0.008921 | 0.020842 | -0.000029 | 0.019493 | 0.014957 | 0.010682 | -0.005286 | 0.021457 | -0.002823 | 0.020085 | 70.463 | Yes |
| rs11134525 | 5 | 156480648 | T/A | 0.082328 | 0.011024 | -0.081562 | 0.022290 | 0.007726 | 0.020399 | 0.014073 | 0.011377 | 0.026625 | 0.023051 | -0.040209 | 0.021100 | 55.772 | Yes |
| rs2040748 | 6 | 31243785 | T/G | 0.073502 | 0.012859 | -0.009288 | 0.026129 | -0.071525 | 0.024088 | -0.005753 | 0.013264 | 0.011163 | 0.026869 | 0.020051 | 0.024824 | 32.673 | Yes |
| rs11753995 | 6 | 160575366 | A/G | 0.073938 | 0.013737 | -0.025252 | 0.027847 | -0.024202 | 0.025657 | -0.004471 | 0.014185 | 0.050430 | 0.028838 | -0.045612 | 0.026590 | 28.970 | No |
| rs74617384 | 6 | 160997118 | T/A | 0.136090 | 0.018381 | 0.015448 | 0.036804 | -0.025823 | 0.034342 | 0.019625 | 0.018974 | 0.000195 | 0.037913 | 0.000094 | 0.035219 | 54.817 | Yes |
| rs983309 | 8 | 9177732 | G/T | 0.071566 | 0.015571 | -0.019011 | 0.031384 | -0.031486 | 0.029483 | 0.070144 | 0.016142 | -0.049888 | 0.032401 | 0.072291 | 0.030503 | 21.124 | No |
| rs2081687 | 8 | 59388565 | C/T | -0.061182 | 0.010721 | 0.050694 | 0.021659 | -0.008044 | 0.020175 | 0.012285 | 0.011055 | -0.036117 | 0.022352 | 0.015435 | 0.020846 | 32.567 | Yes |
| rs6982502 | 8 | 126479362 | T/C | -0.082872 | 0.010056 | 0.052132 | 0.020560 | -0.039720 | 0.019211 | 0.014924 | 0.010389 | 0.011942 | 0.021211 | 0.033000 | 0.019817 | 67.915 | Yes |
| rs2254819 | 9 | 107666414 | C/T | -0.052062 | 0.010073 | 0.063226 | 0.020432 | -0.006976 | 0.018916 | -0.048827 | 0.010397 | -0.003798 | 0.021045 | 0.005622 | 0.019481 | 26.713 | No |
| rs635634 | 9 | 136155000 | T/C | 0.099374 | 0.013039 | -0.022427 | 0.026373 | -0.010540 | 0.024736 | 0.003329 | 0.013465 | 0.026119 | 0.027423 | 0.014223 | 0.025707 | 58.084 | Yes |

**Table S637:** Non-HDL cholesterol $\rightarrow$ HDL cholesterol (37 SNPs, 24 at the stricter selection threshold) (continued)

| | | | | Exposure | | | | | | Outcome | | | | | | | |
| --- | --- | --- | --- | --- | --- | --- | --- | --- | --- | --- | --- | --- | --- | --- | --- | --- | --- |
| SNP | Chr | Position (bp) | EA/OA | $\hat{\gamma}_o$ | SE | $\hat{\gamma}_f$ | SE | $\hat{\gamma}_m$ | SE | $\hat{\beta}_o$ | SE | $\hat{\beta}_f$ | SE | $\hat{\beta}_m$ | SE | $F$ | Strict |
| rs174535 | 11 | 61551356 | C/T | -0.048767 | 0.010563 | -0.018356 | 0.021287 | 0.031691 | 0.019802 | -0.067173 | 0.010906 | -0.004843 | 0.021940 | 0.010972 | 0.020412 | 21.315 | No |
| rs11604424 | 11 | 116651115 | T/C | -0.083335 | 0.012959 | 0.031092 | 0.026308 | -0.003560 | 0.024222 | 0.052438 | 0.013399 | 0.019861 | 0.027186 | -0.006653 | 0.025050 | 41.353 | Yes |
| rs73632737 | 11 | 126226775 | C/G | 0.092602 | 0.019340 | -0.010246 | 0.037957 | -0.028165 | 0.035560 | -0.043240 | 0.019975 | -0.019965 | 0.039196 | 0.027932 | 0.036923 | 22.926 | No |
| rs11158871 | 14 | 71091142 | T/C | -0.054319 | 0.011401 | 0.032524 | 0.023076 | 0.036829 | 0.020930 | -0.002862 | 0.011782 | 0.032840 | 0.023747 | -0.011218 | 0.021603 | 22.700 | No |
| rs2287997 | 16 | 72140553 | A/G | 0.092781 | 0.013321 | -0.033082 | 0.027182 | -0.013591 | 0.025449 | 0.002947 | 0.013783 | -0.000399 | 0.028175 | -0.009782 | 0.026384 | 48.511 | Yes |
| rs11079784 | 17 | 45702280 | C/T | -0.052492 | 0.010044 | 0.013564 | 0.020380 | 0.023454 | 0.019037 | -0.002394 | 0.010363 | 0.024882 | 0.021037 | -0.036320 | 0.019632 | 27.313 | No |
| rs77542162 | 17 | 67081278 | G/A | 0.188305 | 0.033340 | 0.001264 | 0.065288 | -0.027366 | 0.062250 | -0.003691 | 0.034123 | -0.064491 | 0.067113 | 0.057168 | 0.064115 | 31.900 | Yes |
| rs11668477 | 19 | 11195030 | G/A | -0.152014 | 0.012327 | -0.013635 | 0.024729 | 0.034372 | 0.023169 | -0.017401 | 0.012712 | 0.041866 | 0.025489 | -0.005424 | 0.023935 | 152.073 | Yes |
| rs2738447 | 19 | 11227480 | C/A | 0.063867 | 0.010708 | -0.008607 | 0.021704 | 0.006983 | 0.019826 | -0.002999 | 0.011053 | 0.032383 | 0.022415 | -0.044685 | 0.020521 | 35.574 | Yes |
| rs56255430 | 19 | 19477877 | C/A | -0.138186 | 0.018357 | 0.012213 | 0.037110 | 0.013793 | 0.034439 | -0.014848 | 0.019005 | 0.032358 | 0.038252 | -0.017970 | 0.035545 | 56.666 | Yes |
| rs2651106 | 19 | 35440959 | G/A | -0.055104 | 0.011513 | 0.068019 | 0.023351 | 0.038334 | 0.021359 | 0.005244 | 0.011885 | -0.010631 | 0.024093 | 0.004708 | 0.022069 | 22.908 | No |
| rs2965157 | 19 | 45176340 | C/T | -0.260131 | 0.029112 | -0.030956 | 0.058931 | -0.012280 | 0.054277 | 0.103616 | 0.030069 | -0.099952 | 0.061579 | -0.022574 | 0.056752 | 79.844 | Yes |
| rs2927437 | 19 | 45241638 | G/A | -0.059587 | 0.012764 | 0.029905 | 0.025359 | -0.041283 | 0.023677 | 0.016394 | 0.013201 | -0.014393 | 0.026114 | -0.002896 | 0.024411 | 21.794 | No |
| rs4803759 | 19 | 45327459 | C/T | 0.098003 | 0.011487 | 0.000575 | 0.023200 | -0.002352 | 0.021168 | -0.028258 | 0.011864 | -0.003457 | 0.023928 | 0.018486 | 0.021876 | 72.789 | Yes |
| rs394353 | 19 | 45367473 | G/A | 0.075982 | 0.010782 | -0.054851 | 0.021626 | -0.017648 | 0.019643 | -0.018464 | 0.011134 | 0.025859 | 0.022380 | -0.021611 | 0.020382 | 49.662 | Yes |
| rs429358 | 19 | 45411941 | C/T | 0.249871 | 0.013850 | 0.043345 | 0.028136 | -0.020927 | 0.026218 | -0.078043 | 0.014318 | 0.043644 | 0.029096 | -0.057728 | 0.027077 | 325.486 | Yes |
| rs7412 | 19 | 45412079 | T/C | -0.594515 | 0.018296 | -0.005659 | 0.037737 | -0.045700 | 0.034978 | 0.121307 | 0.018900 | -0.070293 | 0.039127 | -0.026686 | 0.036259 | 1055.877 | Yes |
| rs2207132 | 20 | 39142516 | A/G | 0.190220 | 0.027171 | -0.131188 | 0.053917 | 0.040206 | 0.051595 | -0.036541 | 0.027995 | -0.030862 | 0.055574 | 0.073751 | 0.053307 | 49.012 | Yes |

**Table S638:** Non-HDL cholesterol $\rightarrow$ Height (37 SNPs, 24 at the stricter selection threshold)

| | | | | Exposure | | | | | | Outcome | | | | | | | |
|---|---|---|---|---|---|---|---|---|---|---|---|---|---|---|---|---|---|
| SNP | Chr | Position (bp) | EA/OA | $\hat{\gamma}_o$ | SE | $\hat{\gamma}_f$ | SE | $\hat{\gamma}_m$ | SE | $\hat{\beta}_o$ | SE | $\hat{\beta}_f$ | SE | $\hat{\beta}_m$ | SE | $F$ | Strict |
| rs77054090 | 1 | 30757968 | A/G | -0.124099 | 0.026277 | 0.190887 | 0.052958 | 0.035355 | 0.048820 | 0.000956 | 0.021489 | 0.035833 | 0.042409 | -0.038032 | 0.039314 | 22.304 | No |
| rs11591147 | 1 | 55505647 | T/G | -0.534955 | 0.038307 | 0.091616 | 0.080604 | 0.000843 | 0.076843 | 0.010527 | 0.031513 | 0.038657 | 0.064597 | -0.070143 | 0.061768 | 195.020 | Yes |
| rs12740374 | 1 | 109817590 | T/G | -0.151554 | 0.012005 | -0.045952 | 0.024528 | 0.009833 | 0.023050 | -0.002430 | 0.009847 | -0.014508 | 0.019608 | 0.051954 | 0.018490 | 159.371 | Yes |
| rs557933 | 1 | 234853268 | C/A | 0.062241 | 0.010750 | -0.020164 | 0.021865 | -0.011960 | 0.019857 | 0.012980 | 0.008641 | -0.040728 | 0.017386 | 0.013015 | 0.015847 | 33.522 | Yes |
| rs693 | 2 | 21232195 | A/G | 0.107605 | 0.010096 | -0.001668 | 0.020458 | -0.000595 | 0.019091 | 0.006423 | 0.008249 | 0.003656 | 0.016385 | -0.016235 | 0.015309 | 113.597 | Yes |
| rs1260326 | 2 | 27730940 | C/T | -0.051151 | 0.010288 | -0.025181 | 0.020881 | 0.013902 | 0.019475 | 0.021284 | 0.008415 | 0.003639 | 0.016705 | -0.001507 | 0.015585 | 24.720 | No |
| rs41360247 | 2 | 44073656 | C/T | -0.118726 | 0.020727 | -0.065850 | 0.042640 | 0.031619 | 0.040045 | -0.020737 | 0.016922 | 0.005501 | 0.033888 | 0.057486 | 0.031804 | 32.811 | Yes |
| rs2430386 | 2 | 63178111 | T/C | 0.053393 | 0.010623 | -0.059297 | 0.021467 | -0.003979 | 0.019631 | 0.000923 | 0.008545 | -0.000043 | 0.017067 | 0.005065 | 0.015703 | 25.262 | No |
| rs1020526 | 4 | 66202712 | C/T | 0.051396 | 0.010676 | -0.046239 | 0.021244 | -0.045896 | 0.019444 | 0.010886 | 0.008604 | -0.014964 | 0.016847 | -0.003817 | 0.015552 | 23.176 | No |
| rs12916 | 5 | 74656539 | C/T | 0.086763 | 0.010336 | -0.008921 | 0.020842 | -0.000029 | 0.019493 | -0.008853 | 0.008442 | 0.008852 | 0.016610 | 0.010638 | 0.015580 | 70.463 | Yes |
| rs11134525 | 5 | 156480648 | T/A | 0.082328 | 0.011024 | -0.081562 | 0.022290 | 0.007726 | 0.020399 | 0.001791 | 0.008868 | -0.002722 | 0.017658 | -0.003580 | 0.016242 | 55.772 | Yes |
| rs2040748 | 6 | 31243785 | T/G | 0.073502 | 0.012859 | -0.009288 | 0.026129 | -0.071525 | 0.024088 | -0.015715 | 0.010415 | -0.030976 | 0.020812 | 0.001094 | 0.019312 | 32.673 | Yes |
| rs11753995 | 6 | 160575366 | A/G | 0.073938 | 0.013737 | -0.025252 | 0.027847 | -0.024202 | 0.025657 | -0.022215 | 0.011112 | -0.009538 | 0.022067 | 0.034675 | 0.020483 | 28.970 | No |
| rs74617384 | 6 | 160997118 | T/A | 0.136090 | 0.018381 | 0.015448 | 0.036804 | -0.025823 | 0.034342 | -0.006200 | 0.015013 | 0.017963 | 0.029649 | -0.017294 | 0.027700 | 54.817 | Yes |
| rs983309 | 8 | 9177732 | G/T | 0.071566 | 0.015571 | -0.019011 | 0.031384 | -0.031486 | 0.029483 | 0.009302 | 0.012692 | -0.019162 | 0.025093 | 0.007936 | 0.023658 | 21.124 | No |
| rs2081687 | 8 | 59388565 | C/T | -0.061182 | 0.010721 | 0.050694 | 0.021659 | -0.008044 | 0.020175 | -0.002750 | 0.008754 | 0.035745 | 0.017311 | -0.015325 | 0.016184 | 32.567 | Yes |
| rs6982502 | 8 | 126479362 | T/C | -0.082872 | 0.010056 | 0.052132 | 0.020560 | -0.039720 | 0.019211 | 0.007693 | 0.008197 | 0.000835 | 0.016363 | 0.009133 | 0.015348 | 67.915 | Yes |
| rs2254819 | 9 | 107666414 | C/T | -0.052062 | 0.010073 | 0.063226 | 0.020432 | -0.006976 | 0.018916 | 0.001722 | 0.008212 | 0.003386 | 0.016312 | -0.000007 | 0.015157 | 26.713 | No |
| rs635634 | 9 | 136155000 | T/C | 0.099374 | 0.013039 | -0.022427 | 0.026373 | -0.010540 | 0.024736 | -0.011044 | 0.010667 | 0.000806 | 0.021045 | -0.004406 | 0.019819 | 58.084 | Yes |

**Table S638:** Non-HDL cholesterol → Height (37 SNPs, 24 at the stricter selection threshold) (continued)

| | | | | Exposure | | | | | | Outcome | | | | | | | |
|---|---|---|---|---|---|---|---|---|---|---|---|---|---|---|---|---|---|
| SNP | Chr | Position (bp) | EA/OA | $\hat{\gamma}_o$ | SE | $\hat{\gamma}_f$ | SE | $\hat{\gamma}_m$ | SE | $\hat{\beta}_o$ | SE | $\hat{\beta}_f$ | SE | $\hat{\beta}_m$ | SE | $F$ | Strict |
| rs174535 | 11 | 61551356 | C/T | -0.048767 | 0.010563 | -0.018356 | 0.021287 | 0.031691 | 0.019802 | -0.027013 | 0.008654 | 0.004547 | 0.017063 | 0.017426 | 0.015897 | 21.315 | No |
| rs11604424 | 11 | 116651115 | T/C | -0.083335 | 0.012959 | 0.031092 | 0.026308 | -0.003560 | 0.024222 | 0.010460 | 0.010500 | -0.016677 | 0.021057 | 0.006433 | 0.019414 | 41.353 | Yes |
| rs73632737 | 11 | 126226775 | C/G | 0.092602 | 0.019340 | -0.010246 | 0.037957 | -0.028165 | 0.035560 | 0.004227 | 0.015775 | 0.002207 | 0.030302 | 0.014097 | 0.028500 | 22.926 | No |
| rs11158871 | 14 | 71091142 | T/C | -0.054319 | 0.011401 | 0.032524 | 0.023076 | 0.036829 | 0.020930 | -0.006379 | 0.009193 | -0.006285 | 0.018359 | 0.014694 | 0.016731 | 22.700 | No |
| rs2287997 | 16 | 72140553 | A/G | 0.092781 | 0.013321 | -0.033082 | 0.027182 | -0.013591 | 0.025449 | -0.000597 | 0.010799 | 0.044899 | 0.021564 | -0.032232 | 0.020240 | 48.511 | Yes |
| rs11079784 | 17 | 45702280 | C/T | -0.052492 | 0.010044 | 0.013564 | 0.020380 | 0.023454 | 0.019037 | 0.009124 | 0.008189 | 0.029186 | 0.016258 | -0.017538 | 0.015248 | 27.313 | No |
| rs77542162 | 17 | 67081278 | G/A | 0.188305 | 0.033340 | 0.001264 | 0.065288 | -0.027366 | 0.062250 | 0.032922 | 0.027003 | 0.007655 | 0.051963 | 0.029408 | 0.050088 | 31.900 | Yes |
| rs11668477 | 19 | 11195030 | G/A | -0.152014 | 0.012327 | -0.013635 | 0.024729 | 0.034372 | 0.023169 | 0.009011 | 0.010052 | -0.008036 | 0.019824 | 0.013424 | 0.018655 | 152.073 | Yes |
| rs2738447 | 19 | 11227480 | C/A | 0.063867 | 0.010708 | -0.008607 | 0.021704 | 0.006983 | 0.019826 | -0.013011 | 0.008622 | 0.007123 | 0.017212 | -0.004031 | 0.015818 | 35.574 | Yes |
| rs56255430 | 19 | 19477877 | C/A | -0.138186 | 0.018357 | 0.012213 | 0.037110 | 0.013793 | 0.034439 | -0.050854 | 0.014915 | 0.018722 | 0.029675 | 0.021942 | 0.027705 | 56.666 | Yes |
| rs2651106 | 19 | 35440959 | G/A | -0.055104 | 0.011513 | 0.068019 | 0.023351 | 0.038334 | 0.021359 | 0.002604 | 0.009272 | 0.009810 | 0.018553 | -0.018395 | 0.017033 | 22.908 | No |
| rs2965157 | 19 | 45176340 | C/T | -0.260131 | 0.029112 | -0.030956 | 0.058931 | -0.012280 | 0.054277 | 0.009577 | 0.023860 | -0.064258 | 0.047777 | 0.050512 | 0.044003 | 79.844 | Yes |
| rs2927437 | 19 | 45241638 | G/A | -0.059587 | 0.012764 | 0.029905 | 0.025359 | -0.041283 | 0.023677 | 0.006768 | 0.010438 | -0.003412 | 0.020332 | -0.012424 | 0.019091 | 21.794 | No |
| rs4803759 | 19 | 45327459 | C/T | 0.098003 | 0.011487 | 0.000575 | 0.023200 | -0.002352 | 0.021168 | 0.011890 | 0.009270 | 0.001387 | 0.018393 | -0.022024 | 0.016903 | 72.789 | Yes |
| rs394353 | 19 | 45367473 | G/A | 0.075982 | 0.010782 | -0.054851 | 0.021626 | -0.017648 | 0.019643 | 0.011827 | 0.008674 | 0.003287 | 0.017133 | -0.030501 | 0.015666 | 49.662 | Yes |
| rs429358 | 19 | 45411941 | C/T | 0.249871 | 0.013850 | 0.043345 | 0.028136 | -0.020927 | 0.026218 | 0.011841 | 0.011361 | -0.008165 | 0.022606 | -0.012433 | 0.021169 | 325.486 | Yes |
| rs7412 | 19 | 45412079 | T/C | -0.594515 | 0.018296 | -0.005659 | 0.037737 | -0.045700 | 0.034978 | 0.011803 | 0.015001 | -0.011806 | 0.030133 | 0.011279 | 0.028089 | 1055.877 | Yes |
| rs2207132 | 20 | 39142516 | A/G | 0.190220 | 0.027171 | -0.131188 | 0.053917 | 0.040206 | 0.051595 | -0.024422 | 0.022239 | -0.005387 | 0.043085 | 0.016138 | 0.041784 | 49.012 | Yes |

**Table S639:** Non-HDL cholesterol $\rightarrow$ Hourly income (37 SNPs, 24 at the stricter selection threshold)

| | | | | Exposure | | | | | | Outcome | | | | | | | |
|---|---|---|---|---|---|---|---|---|---|---|---|---|---|---|---|---|---|
| SNP | Chr | Position (bp) | EA/OA | $\hat{\gamma}_o$ | SE | $\hat{\gamma}_f$ | SE | $\hat{\gamma}_m$ | SE | $\hat{\beta}_o$ | SE | $\hat{\beta}_f$ | SE | $\hat{\beta}_m$ | SE | $F$ | Strict |
| rs77054090 | 1 | 30757968 | A/G | -0.124099 | 0.026277 | 0.190887 | 0.052958 | 0.035355 | 0.048820 | 0.040492 | 0.031086 | -0.020905 | 0.057646 | -0.062622 | 0.052572 | 22.304 | No |
| rs11591147 | 1 | 55505647 | T/G | -0.534955 | 0.038307 | 0.091616 | 0.080604 | 0.000843 | 0.076843 | 0.032240 | 0.044847 | 0.045736 | 0.087084 | -0.079612 | 0.082481 | 195.020 | Yes |
| rs12740374 | 1 | 109817590 | T/G | -0.151554 | 0.012005 | -0.045952 | 0.024528 | 0.009833 | 0.023050 | -0.021390 | 0.014208 | -0.012040 | 0.026539 | 0.054453 | 0.024637 | 159.371 | Yes |
| rs557933 | 1 | 234853268 | C/A | 0.062241 | 0.010750 | -0.020164 | 0.021865 | -0.011960 | 0.019857 | 0.015160 | 0.012789 | -0.017863 | 0.023753 | -0.020711 | 0.021167 | 33.522 | Yes |
| rs693 | 2 | 21232195 | A/G | 0.107605 | 0.010096 | -0.001668 | 0.020458 | -0.000595 | 0.019091 | 0.010084 | 0.011932 | 0.001603 | 0.022133 | -0.016338 | 0.020391 | 113.597 | Yes |
| rs1260326 | 2 | 27730940 | C/T | -0.051151 | 0.010288 | -0.025181 | 0.020881 | 0.013902 | 0.019475 | -0.000276 | 0.012202 | 0.001377 | 0.022543 | -0.003898 | 0.020716 | 24.720 | No |
| rs41360247 | 2 | 44073656 | C/T | -0.118726 | 0.020727 | -0.065850 | 0.042640 | 0.031619 | 0.040045 | -0.041611 | 0.024276 | 0.038418 | 0.046585 | 0.039780 | 0.042933 | 32.811 | Yes |
| rs2430386 | 2 | 63178111 | T/C | 0.053393 | 0.010623 | -0.059297 | 0.021467 | -0.003979 | 0.019631 | -0.025442 | 0.012587 | 0.046801 | 0.023311 | 0.012736 | 0.020955 | 25.262 | No |
| rs1020526 | 4 | 66202712 | C/T | 0.051396 | 0.010676 | -0.046239 | 0.021244 | -0.045896 | 0.019444 | 0.003864 | 0.012720 | -0.010203 | 0.023192 | -0.006695 | 0.020845 | 23.176 | No |
| rs12916 | 5 | 74656539 | C/T | 0.086763 | 0.010336 | -0.008921 | 0.020842 | -0.000029 | 0.019493 | -0.010569 | 0.012240 | -0.000814 | 0.022618 | 0.030990 | 0.020879 | 70.463 | Yes |
| rs11134525 | 5 | 156480648 | T/A | 0.082328 | 0.011024 | -0.081562 | 0.022290 | 0.007726 | 0.020399 | -0.012673 | 0.013060 | 0.016549 | 0.024178 | 0.009329 | 0.021696 | 55.772 | Yes |
| rs2040748 | 6 | 31243785 | T/G | 0.073502 | 0.012859 | -0.009288 | 0.026129 | -0.071525 | 0.024088 | -0.028643 | 0.015329 | 0.019487 | 0.028459 | 0.015531 | 0.025771 | 32.673 | Yes |
| rs11753995 | 6 | 160575366 | A/G | 0.073938 | 0.013737 | -0.025252 | 0.027847 | -0.024202 | 0.025657 | -0.003926 | 0.016208 | 0.007778 | 0.030357 | 0.014982 | 0.027540 | 28.970 | No |
| rs74617384 | 6 | 160997118 | T/A | 0.136090 | 0.018381 | 0.015448 | 0.036804 | -0.025823 | 0.034342 | -0.002848 | 0.021587 | -0.002371 | 0.039746 | 0.001002 | 0.036766 | 54.817 | Yes |
| rs983309 | 8 | 9177732 | G/T | 0.071566 | 0.015571 | -0.019011 | 0.031384 | -0.031486 | 0.029483 | -0.028477 | 0.018355 | 0.090904 | 0.034123 | -0.044200 | 0.031531 | 21.124 | No |
| rs2081687 | 8 | 59388565 | C/T | -0.061182 | 0.010721 | 0.050694 | 0.021659 | -0.008044 | 0.020175 | 0.012255 | 0.012638 | -0.040427 | 0.023424 | 0.010284 | 0.021617 | 32.567 | Yes |
| rs6982502 | 8 | 126479362 | T/C | -0.082872 | 0.010056 | 0.052132 | 0.020560 | -0.039720 | 0.019211 | 0.000354 | 0.011937 | 0.024797 | 0.022198 | -0.017403 | 0.020431 | 67.915 | Yes |
| rs2254819 | 9 | 107666414 | C/T | -0.052062 | 0.010073 | 0.063226 | 0.020432 | -0.006976 | 0.018916 | 0.019830 | 0.011869 | -0.026023 | 0.022061 | -0.018540 | 0.020138 | 26.713 | No |
| rs635634 | 9 | 136155000 | T/C | 0.099374 | 0.013039 | -0.022427 | 0.026373 | -0.010540 | 0.024736 | 0.005528 | 0.015423 | -0.013123 | 0.028512 | 0.009237 | 0.026429 | 58.084 | Yes |

**Table S639:** Non-HDL cholesterol → Hourly income (37 SNPs, 24 at the stricter selection threshold) (continued)

| | | | | Exposure | | | | | | Outcome | | | | | | | |
|---|---|---|---|---|---|---|---|---|---|---|---|---|---|---|---|---|---|
| SNP | Chr | Position (bp) | EA/OA | $\hat{\gamma}_o$ | SE | $\hat{\gamma}_f$ | SE | $\hat{\gamma}_m$ | SE | $\hat{\beta}_o$ | SE | $\hat{\beta}_f$ | SE | $\hat{\beta}_m$ | SE | $F$ | Strict |
| rs174535 | 11 | 61551356 | C/T | -0.048767 | 0.010563 | -0.018356 | 0.021287 | 0.031691 | 0.019802 | -0.012460 | 0.012535 | 0.006126 | 0.023175 | 0.022693 | 0.021211 | 21.315 | No |
| rs11604424 | 11 | 116651115 | T/C | -0.083335 | 0.012959 | 0.031092 | 0.026308 | -0.003560 | 0.024222 | -0.007130 | 0.015389 | 0.029057 | 0.028606 | -0.016192 | 0.025844 | 41.353 | Yes |
| rs73632737 | 11 | 126226775 | C/G | 0.092602 | 0.019340 | -0.010246 | 0.037957 | -0.028165 | 0.035560 | -0.009266 | 0.022875 | -0.015077 | 0.041444 | 0.043942 | 0.038297 | 22.926 | No |
| rs11158871 | 14 | 71091142 | T/C | -0.054319 | 0.011401 | 0.032524 | 0.023076 | 0.036829 | 0.020930 | -0.019870 | 0.013517 | 0.056579 | 0.025046 | -0.015544 | 0.022270 | 22.700 | No |
| rs2287997 | 16 | 72140553 | A/G | 0.092781 | 0.013321 | -0.033082 | 0.027182 | -0.013591 | 0.025449 | -0.020123 | 0.015746 | 0.032014 | 0.029161 | -0.002415 | 0.026876 | 48.511 | Yes |
| rs11079784 | 17 | 45702280 | C/T | -0.052492 | 0.010044 | 0.013564 | 0.020380 | 0.023454 | 0.019037 | -0.003743 | 0.011883 | 0.041778 | 0.022023 | -0.033345 | 0.020309 | 27.313 | No |
| rs77542162 | 17 | 67081278 | G/A | 0.188305 | 0.033340 | 0.001264 | 0.065288 | -0.027366 | 0.062250 | -0.056983 | 0.039529 | 0.192918 | 0.071868 | -0.089293 | 0.067549 | 31.900 | Yes |
| rs11668477 | 19 | 11195030 | G/A | -0.152014 | 0.012327 | -0.013635 | 0.024729 | 0.034372 | 0.023169 | 0.015531 | 0.014599 | 0.001204 | 0.026876 | -0.048199 | 0.024839 | 152.073 | Yes |
| rs2738447 | 19 | 11227480 | C/A | 0.063867 | 0.010708 | -0.008607 | 0.021704 | 0.006983 | 0.019826 | -0.011419 | 0.012784 | 0.005706 | 0.023685 | 0.014641 | 0.021221 | 35.574 | Yes |
| rs56255430 | 19 | 19477877 | C/A | -0.138186 | 0.018357 | 0.012213 | 0.037110 | 0.013793 | 0.034439 | -0.000339 | 0.021645 | 0.042293 | 0.040592 | -0.043857 | 0.037268 | 56.666 | Yes |
| rs2651106 | 19 | 35440959 | G/A | -0.055104 | 0.011513 | 0.068019 | 0.023351 | 0.038334 | 0.021359 | -0.004516 | 0.013589 | 0.027165 | 0.025325 | -0.022237 | 0.022691 | 22.908 | No |
| rs2965157 | 19 | 45176340 | C/T | -0.260131 | 0.029112 | -0.030956 | 0.058931 | -0.012280 | 0.054277 | 0.040517 | 0.034360 | -0.056372 | 0.064240 | -0.042342 | 0.058156 | 79.844 | Yes |
| rs2927437 | 19 | 45241638 | G/A | -0.059587 | 0.012764 | 0.029905 | 0.025359 | -0.041283 | 0.023677 | -0.014138 | 0.015148 | 0.021221 | 0.027500 | 0.009703 | 0.025347 | 21.794 | No |
| rs4803759 | 19 | 45327459 | C/T | 0.098003 | 0.011487 | 0.000575 | 0.023200 | -0.002352 | 0.021168 | 0.003970 | 0.013626 | 0.037358 | 0.025293 | -0.038517 | 0.022683 | 72.789 | Yes |
| rs394353 | 19 | 45367473 | G/A | 0.075982 | 0.010782 | -0.054851 | 0.021626 | -0.017648 | 0.019643 | -0.006759 | 0.012851 | -0.006224 | 0.023588 | 0.023153 | 0.020959 | 49.662 | Yes |
| rs429358 | 19 | 45411941 | C/T | 0.249871 | 0.013850 | 0.043345 | 0.028136 | -0.020927 | 0.026218 | 0.001000 | 0.016294 | -0.019335 | 0.030407 | 0.005667 | 0.027870 | 325.486 | Yes |
| rs7412 | 19 | 45412079 | T/C | -0.594515 | 0.018296 | -0.005659 | 0.037737 | -0.045700 | 0.034978 | 0.000699 | 0.021693 | -0.004992 | 0.040831 | -0.004046 | 0.037425 | 1055.877 | Yes |
| rs2207132 | 20 | 39142516 | A/G | 0.190220 | 0.027171 | -0.131188 | 0.053917 | 0.040206 | 0.051595 | 0.041738 | 0.032195 | -0.053356 | 0.057906 | -0.036011 | 0.055513 | 49.012 | Yes |

**Table S640:** Non-HDL cholesterol $\rightarrow$ Household income (37 SNPs, 24 at the stricter selection threshold)

| | | | | Exposure | | | | | | Outcome | | | | | | | |
|---|---|---|---|---|---|---|---|---|---|---|---|---|---|---|---|---|---|
| SNP | Chr | Position (bp) | EA/OA | $\hat{\gamma}_o$ | SE | $\hat{\gamma}_f$ | SE | $\hat{\gamma}_m$ | SE | $\hat{\beta}_o$ | SE | $\hat{\beta}_f$ | SE | $\hat{\beta}_m$ | SE | $F$ | Strict |
| rs77054090 | 1 | 30757968 | A/G | -0.124099 | 0.026277 | 0.190887 | 0.052958 | 0.035355 | 0.048820 | 0.028510 | 0.025440 | -0.024297 | 0.050012 | -0.034734 | 0.046277 | 22.304 | No |
| rs11591147 | 1 | 55505647 | T/G | -0.534955 | 0.038307 | 0.091616 | 0.080604 | 0.000843 | 0.076843 | 0.019066 | 0.036510 | 0.019960 | 0.076441 | -0.055235 | 0.072307 | 195.020 | Yes |
| rs12740374 | 1 | 109817590 | T/G | -0.151554 | 0.012005 | -0.045952 | 0.024528 | 0.009833 | 0.023050 | -0.028497 | 0.011640 | 0.034091 | 0.023239 | 0.029592 | 0.021754 | 159.371 | Yes |
| rs557933 | 1 | 234853268 | C/A | 0.062241 | 0.010750 | -0.020164 | 0.021865 | -0.011960 | 0.019857 | -0.003315 | 0.010398 | 0.000911 | 0.020640 | -0.001921 | 0.018666 | 33.522 | Yes |
| rs693 | 2 | 21232195 | A/G | 0.107605 | 0.010096 | -0.001668 | 0.020458 | -0.000595 | 0.019091 | 0.003259 | 0.009742 | 0.004415 | 0.019358 | -0.006836 | 0.017963 | 113.597 | Yes |
| rs1260326 | 2 | 27730940 | C/T | -0.051151 | 0.010288 | -0.025181 | 0.020881 | 0.013902 | 0.019475 | 0.004783 | 0.009924 | 0.013119 | 0.019667 | -0.016729 | 0.018217 | 24.720 | No |
| rs41360247 | 2 | 44073656 | C/T | -0.118726 | 0.020727 | -0.065850 | 0.042640 | 0.031619 | 0.040045 | -0.013009 | 0.019799 | 0.028221 | 0.040398 | -0.015197 | 0.037725 | 32.811 | Yes |
| rs2430386 | 2 | 63178111 | T/C | 0.053393 | 0.010623 | -0.059297 | 0.021467 | -0.003979 | 0.019631 | -0.000616 | 0.010253 | 0.013113 | 0.020395 | 0.000105 | 0.018565 | 25.262 | No |
| rs1020526 | 4 | 66202712 | C/T | 0.051396 | 0.010676 | -0.046239 | 0.021244 | -0.045896 | 0.019444 | 0.027072 | 0.010306 | -0.034542 | 0.020081 | -0.031729 | 0.018300 | 23.176 | No |
| rs12916 | 5 | 74656539 | C/T | 0.086763 | 0.010336 | -0.008921 | 0.020842 | -0.000029 | 0.019493 | 0.001497 | 0.009964 | -0.005975 | 0.019628 | 0.018647 | 0.018317 | 70.463 | Yes |
| rs11134525 | 5 | 156480648 | T/A | 0.082328 | 0.011024 | -0.081562 | 0.022290 | 0.007726 | 0.020399 | 0.006342 | 0.010609 | 0.011563 | 0.020990 | -0.022529 | 0.019168 | 55.772 | Yes |
| rs2040748 | 6 | 31243785 | T/G | 0.073502 | 0.012859 | -0.009288 | 0.026129 | -0.071525 | 0.024088 | -0.012375 | 0.012407 | -0.021187 | 0.024722 | 0.023071 | 0.022655 | 32.673 | Yes |
| rs11753995 | 6 | 160575366 | A/G | 0.073938 | 0.013737 | -0.025252 | 0.027847 | -0.024202 | 0.025657 | -0.014657 | 0.013249 | 0.025915 | 0.026368 | 0.006586 | 0.024120 | 28.970 | No |
| rs74617384 | 6 | 160997118 | T/A | 0.136090 | 0.018381 | 0.015448 | 0.036804 | -0.025823 | 0.034342 | 0.009349 | 0.017730 | -0.025205 | 0.034806 | -0.012699 | 0.032295 | 54.817 | Yes |
| rs983309 | 8 | 9177732 | G/T | 0.071566 | 0.015571 | -0.019011 | 0.031384 | -0.031486 | 0.029483 | -0.010878 | 0.014967 | 0.024410 | 0.029687 | -0.012239 | 0.027692 | 21.124 | No |
| rs2081687 | 8 | 59388565 | C/T | -0.061182 | 0.010721 | 0.050694 | 0.021659 | -0.008044 | 0.020175 | 0.006494 | 0.010321 | -0.032843 | 0.020515 | 0.021565 | 0.019057 | 32.567 | Yes |
| rs6982502 | 8 | 126479362 | T/C | -0.082872 | 0.010056 | 0.052132 | 0.020560 | -0.039720 | 0.019211 | -0.002983 | 0.009705 | 0.012524 | 0.019433 | -0.014833 | 0.018080 | 67.915 | Yes |
| rs2254819 | 9 | 107666414 | C/T | -0.052062 | 0.010073 | 0.063226 | 0.020432 | -0.006976 | 0.018916 | 0.002162 | 0.009700 | -0.019412 | 0.019254 | 0.017335 | 0.017790 | 26.713 | No |
| rs635634 | 9 | 136155000 | T/C | 0.099374 | 0.013039 | -0.022427 | 0.026373 | -0.010540 | 0.024736 | -0.003686 | 0.012582 | -0.016716 | 0.024969 | 0.020655 | 0.023394 | 58.084 | Yes |

**Table S640:** Non-HDL cholesterol $\rightarrow$ Household income (37 SNPs, 24 at the stricter selection threshold) (continued)

| | | | | Exposure | | | | | | Outcome | | | | | | | |
|---|---|---|---|---|---|---|---|---|---|---|---|---|---|---|---|---|---|
| SNP | Chr | Position (bp) | EA/OA | $\hat{\gamma}_o$ | SE | $\hat{\gamma}_f$ | SE | $\hat{\gamma}_m$ | SE | $\hat{\beta}_o$ | SE | $\hat{\beta}_f$ | SE | $\hat{\beta}_m$ | SE | $F$ | Strict |
| rs174535 | 11 | 61551356 | C/T | -0.048767 | 0.010563 | -0.018356 | 0.021287 | 0.031691 | 0.019802 | -0.004368 | 0.010212 | 0.039632 | 0.020132 | -0.026825 | 0.018624 | 21.315 | No |
| rs11604424 | 11 | 116651115 | T/C | -0.083335 | 0.012959 | 0.031092 | 0.026308 | -0.003560 | 0.024222 | 0.016900 | 0.012527 | -0.037912 | 0.025115 | 0.004646 | 0.022978 | 41.353 | Yes |
| rs73632737 | 11 | 126226775 | C/G | 0.092602 | 0.019340 | -0.010246 | 0.037957 | -0.028165 | 0.035560 | -0.009376 | 0.018709 | -0.039829 | 0.036092 | 0.068466 | 0.033731 | 22.926 | No |
| rs11158871 | 14 | 71091142 | T/C | -0.054319 | 0.011401 | 0.032524 | 0.023076 | 0.036829 | 0.020930 | -0.007810 | 0.011011 | -0.011026 | 0.021836 | 0.024619 | 0.019739 | 22.700 | No |
| rs2287997 | 16 | 72140553 | A/G | 0.092781 | 0.013321 | -0.033082 | 0.027182 | -0.013591 | 0.025449 | -0.005509 | 0.012807 | -0.002731 | 0.025667 | 0.003079 | 0.023888 | 48.511 | Yes |
| rs11079784 | 17 | 45702280 | C/T | -0.052492 | 0.010044 | 0.013564 | 0.020380 | 0.023454 | 0.019037 | 0.007376 | 0.009661 | -0.004730 | 0.019189 | -0.006603 | 0.017894 | 27.313 | No |
| rs77542162 | 17 | 67081278 | G/A | 0.188305 | 0.033340 | 0.001264 | 0.065288 | -0.027366 | 0.062250 | -0.027631 | 0.032088 | 0.130830 | 0.062564 | -0.073924 | 0.060076 | 31.900 | Yes |
| rs11668477 | 19 | 11195030 | G/A | -0.152014 | 0.012327 | -0.013635 | 0.024729 | 0.034372 | 0.023169 | 0.008912 | 0.011915 | 0.007126 | 0.023366 | -0.024312 | 0.021906 | 152.073 | Yes |
| rs2738447 | 19 | 11227480 | C/A | 0.063867 | 0.010708 | -0.008607 | 0.021704 | 0.006983 | 0.019826 | -0.017131 | 0.010333 | 0.016072 | 0.020443 | 0.012495 | 0.018620 | 35.574 | Yes |
| rs56255430 | 19 | 19477877 | C/A | -0.138186 | 0.018357 | 0.012213 | 0.037110 | 0.013793 | 0.034439 | -0.011893 | 0.017730 | -0.043405 | 0.035254 | 0.054100 | 0.032691 | 56.666 | Yes |
| rs2651106 | 19 | 35440959 | G/A | -0.055104 | 0.011513 | 0.068019 | 0.023351 | 0.038334 | 0.021359 | -0.001710 | 0.011083 | 0.015984 | 0.021933 | -0.018375 | 0.019935 | 22.908 | No |
| rs2965157 | 19 | 45176340 | C/T | -0.260131 | 0.029112 | -0.030956 | 0.058931 | -0.012280 | 0.054277 | 0.011652 | 0.028291 | 0.001624 | 0.056691 | -0.026218 | 0.051596 | 79.844 | Yes |
| rs2927437 | 19 | 45241638 | G/A | -0.059587 | 0.012764 | 0.029905 | 0.025359 | -0.041283 | 0.023677 | -0.027536 | 0.012319 | 0.024314 | 0.024022 | 0.023502 | 0.022436 | 21.794 | No |
| rs4803759 | 19 | 45327459 | C/T | 0.098003 | 0.011487 | 0.000575 | 0.023200 | -0.002352 | 0.021168 | 0.007784 | 0.011092 | 0.010271 | 0.021963 | -0.023715 | 0.019976 | 72.789 | Yes |
| rs394353 | 19 | 45367473 | G/A | 0.075982 | 0.010782 | -0.054851 | 0.021626 | -0.017648 | 0.019643 | -0.002895 | 0.010421 | 0.000630 | 0.020391 | 0.002887 | 0.018399 | 49.662 | Yes |
| rs429358 | 19 | 45411941 | C/T | 0.249871 | 0.013850 | 0.043345 | 0.028136 | -0.020927 | 0.026218 | -0.015704 | 0.013404 | 0.053963 | 0.026623 | -0.028530 | 0.024729 | 325.486 | Yes |
| rs7412 | 19 | 45412079 | T/C | -0.594515 | 0.018296 | -0.005659 | 0.037737 | -0.045700 | 0.034978 | 0.031431 | 0.017809 | -0.049895 | 0.035996 | -0.013040 | 0.033293 | 1055.877 | Yes |
| rs2207132 | 20 | 39142516 | A/G | 0.190220 | 0.027171 | -0.131188 | 0.053917 | 0.040206 | 0.051595 | 0.048256 | 0.026119 | -0.093834 | 0.050674 | -0.005681 | 0.048578 | 49.012 | Yes |

**Table S641:** Non-HDL cholesterol → Migraine (37 SNPs, 24 at the stricter selection threshold)

| | | | | Exposure | | | | | | Outcome | | | | | | | |
|---|---|---|---|---|---|---|---|---|---|---|---|---|---|---|---|---|---|
| SNP | Chr | Position (bp) | EA/OA | $\hat{\gamma}_o$ | SE | $\hat{\gamma}_f$ | SE | $\hat{\gamma}_m$ | SE | $\hat{\beta}_o$ | SE | $\hat{\beta}_f$ | SE | $\hat{\beta}_m$ | SE | $F$ | Strict |
| rs77054090 | 1 | 30757968 | A/G | -0.124099 | 0.026277 | 0.190887 | 0.052958 | 0.035355 | 0.048820 | -0.011002 | 0.008260 | 0.021103 | 0.016584 | 0.000019 | 0.015279 | 22.304 | No |
| rs11591147 | 1 | 55505647 | T/G | -0.534955 | 0.038307 | 0.091616 | 0.080604 | 0.000843 | 0.076843 | -0.003093 | 0.011983 | -0.000546 | 0.025306 | 0.002293 | 0.023886 | 195.020 | Yes |
| rs12740374 | 1 | 109817590 | T/G | -0.151554 | 0.012005 | -0.045952 | 0.024528 | 0.009833 | 0.023050 | -0.000483 | 0.003782 | 0.003265 | 0.007663 | -0.006027 | 0.007198 | 159.371 | Yes |
| rs557933 | 1 | 234853268 | C/A | 0.062241 | 0.010750 | -0.020164 | 0.021865 | -0.011960 | 0.019857 | -0.003935 | 0.003413 | 0.012144 | 0.006812 | -0.006350 | 0.006156 | 33.522 | Yes |
| rs693 | 2 | 21232195 | A/G | 0.107605 | 0.010096 | -0.001668 | 0.020458 | -0.000595 | 0.019091 | -0.001612 | 0.003173 | -0.000240 | 0.006374 | 0.000627 | 0.005926 | 113.597 | Yes |
| rs1260326 | 2 | 27730940 | C/T | -0.051151 | 0.010288 | -0.025181 | 0.020881 | 0.013902 | 0.019475 | -0.005312 | 0.003240 | 0.003619 | 0.006530 | 0.004600 | 0.006061 | 24.720 | No |
| rs41360247 | 2 | 44073656 | C/T | -0.118726 | 0.020727 | -0.065850 | 0.042640 | 0.031619 | 0.040045 | 0.007713 | 0.006506 | -0.001425 | 0.013377 | -0.011500 | 0.012493 | 32.811 | Yes |
| rs2430386 | 2 | 63178111 | T/C | 0.053393 | 0.010623 | -0.059297 | 0.021467 | -0.003979 | 0.019631 | -0.005082 | 0.003371 | 0.007183 | 0.006768 | 0.004186 | 0.006167 | 25.262 | No |
| rs1020526 | 4 | 66202712 | C/T | 0.051396 | 0.010676 | -0.046239 | 0.021244 | -0.045896 | 0.019444 | 0.006694 | 0.003387 | 0.004975 | 0.006666 | -0.021246 | 0.006079 | 23.176 | No |
| rs12916 | 5 | 74656539 | C/T | 0.086763 | 0.010336 | -0.008921 | 0.020842 | -0.000029 | 0.019493 | -0.000288 | 0.003251 | 0.001156 | 0.006511 | 0.003236 | 0.006080 | 70.463 | Yes |
| rs11134525 | 5 | 156480648 | T/A | 0.082328 | 0.011024 | -0.081562 | 0.022290 | 0.007726 | 0.020399 | 0.000062 | 0.003492 | -0.010221 | 0.006970 | 0.010782 | 0.006369 | 55.772 | Yes |
| rs2040748 | 6 | 31243785 | T/G | 0.073502 | 0.012859 | -0.009288 | 0.026129 | -0.071525 | 0.024088 | 0.004114 | 0.004074 | -0.016784 | 0.008206 | 0.004726 | 0.007535 | 32.673 | Yes |
| rs11753995 | 6 | 160575366 | A/G | 0.073938 | 0.013737 | -0.025252 | 0.027847 | -0.024202 | 0.025657 | -0.002917 | 0.004331 | 0.000852 | 0.008734 | 0.004222 | 0.008016 | 28.970 | No |
| rs74617384 | 6 | 160997118 | T/A | 0.136090 | 0.018381 | 0.015448 | 0.036804 | -0.025823 | 0.034342 | 0.008108 | 0.005786 | -0.016115 | 0.011428 | -0.003574 | 0.010650 | 54.817 | Yes |
| rs983309 | 8 | 9177732 | G/T | 0.071566 | 0.015571 | -0.019011 | 0.031384 | -0.031486 | 0.029483 | -0.002968 | 0.004884 | 0.002091 | 0.009819 | 0.000243 | 0.009214 | 21.124 | No |
| rs2081687 | 8 | 59388565 | C/T | -0.061182 | 0.010721 | 0.050694 | 0.021659 | -0.008044 | 0.020175 | 0.000281 | 0.003368 | -0.000759 | 0.006772 | 0.002777 | 0.006318 | 32.567 | Yes |
| rs6982502 | 8 | 126479362 | T/C | -0.082872 | 0.010056 | 0.052132 | 0.020560 | -0.039720 | 0.019211 | 0.000503 | 0.003159 | 0.008156 | 0.006406 | -0.007843 | 0.005981 | 67.915 | Yes |
| rs2254819 | 9 | 107666414 | C/T | -0.052062 | 0.010073 | 0.063226 | 0.020432 | -0.006976 | 0.018916 | 0.002691 | 0.003167 | -0.003219 | 0.006395 | -0.001893 | 0.005912 | 26.713 | No |
| rs635634 | 9 | 136155000 | T/C | 0.099374 | 0.013039 | -0.022427 | 0.026373 | -0.010540 | 0.024736 | 0.007894 | 0.004094 | 0.008235 | 0.008224 | -0.016945 | 0.007717 | 58.084 | Yes |

**Table S641:** Non-HDL cholesterol → Migraine (37 SNPs, 24 at the stricter selection threshold) (continued)

| | | | | Exposure | | | | | | Outcome | | | | | | | |
| --- | --- | --- | --- | --- | --- | --- | --- | --- | --- | --- | --- | --- | --- | --- | --- | --- | --- |
| SNP | Chr | Position (bp) | EA/OA | $\hat{\gamma}_o$ | SE | $\hat{\gamma}_f$ | SE | $\hat{\gamma}_m$ | SE | $\hat{\beta}_o$ | SE | $\hat{\beta}_f$ | SE | $\hat{\beta}_m$ | SE | $F$ | Strict |
| rs174535 | 11 | 61551356 | C/T | -0.048767 | 0.010563 | -0.018356 | 0.021287 | 0.031691 | 0.019802 | 0.003069 | 0.003319 | -0.006041 | 0.006656 | -0.001798 | 0.006190 | 21.315 | No |
| rs11604424 | 11 | 116651115 | T/C | -0.083335 | 0.012959 | 0.031092 | 0.026308 | -0.003560 | 0.024222 | 0.008165 | 0.004087 | -0.010005 | 0.008284 | -0.001777 | 0.007607 | 41.353 | Yes |
| rs73632737 | 11 | 126226775 | C/G | 0.092602 | 0.019340 | -0.010246 | 0.037957 | -0.028165 | 0.035560 | 0.002785 | 0.006070 | 0.008720 | 0.011974 | -0.015854 | 0.011113 | 22.926 | No |
| rs11158871 | 14 | 71091142 | T/C | -0.054319 | 0.011401 | 0.032524 | 0.023076 | 0.036829 | 0.020930 | -0.004223 | 0.003610 | 0.004930 | 0.007218 | 0.002349 | 0.006535 | 22.700 | No |
| rs2287997 | 16 | 72140553 | A/G | 0.092781 | 0.013321 | -0.033082 | 0.027182 | -0.013591 | 0.025449 | -0.004816 | 0.004198 | 0.001604 | 0.008523 | 0.006622 | 0.007919 | 48.511 | Yes |
| rs11079784 | 17 | 45702280 | C/T | -0.052492 | 0.010044 | 0.013564 | 0.020380 | 0.023454 | 0.019037 | 0.001917 | 0.003150 | -0.001074 | 0.006357 | -0.002503 | 0.005935 | 27.313 | No |
| rs77542162 | 17 | 67081278 | G/A | 0.188305 | 0.033340 | 0.001264 | 0.065288 | -0.027366 | 0.062250 | -0.011221 | 0.010317 | 0.005384 | 0.020301 | 0.021868 | 0.019458 | 31.900 | Yes |
| rs11668477 | 19 | 11195030 | G/A | -0.152014 | 0.012327 | -0.013635 | 0.024729 | 0.034372 | 0.023169 | 0.006315 | 0.003877 | -0.003781 | 0.007757 | -0.008327 | 0.007259 | 152.073 | Yes |
| rs2738447 | 19 | 11227480 | C/A | 0.063867 | 0.010708 | -0.008607 | 0.021704 | 0.006983 | 0.019826 | -0.005593 | 0.003397 | 0.004333 | 0.006805 | 0.005453 | 0.006196 | 35.574 | Yes |
| rs56255430 | 19 | 19477877 | C/A | -0.138186 | 0.018357 | 0.012213 | 0.037110 | 0.013793 | 0.034439 | 0.003046 | 0.005779 | -0.001142 | 0.011651 | -0.004541 | 0.010817 | 56.666 | Yes |
| rs2651106 | 19 | 35440959 | G/A | -0.055104 | 0.011513 | 0.068019 | 0.023351 | 0.038334 | 0.021359 | 0.000895 | 0.003646 | 0.005429 | 0.007316 | -0.007668 | 0.006653 | 22.908 | No |
| rs2965157 | 19 | 45176340 | C/T | -0.260131 | 0.029112 | -0.030956 | 0.058931 | -0.012280 | 0.054277 | 0.009096 | 0.009157 | 0.023099 | 0.018545 | -0.042493 | 0.016919 | 79.844 | Yes |
| rs2927437 | 19 | 45241638 | G/A | -0.059587 | 0.012764 | 0.029905 | 0.025359 | -0.041283 | 0.023677 | 0.003967 | 0.004005 | -0.010891 | 0.007932 | 0.005006 | 0.007415 | 21.794 | No |
| rs4803759 | 19 | 45327459 | C/T | 0.098003 | 0.011487 | 0.000575 | 0.023200 | -0.002352 | 0.021168 | 0.001036 | 0.003629 | -0.004224 | 0.007249 | -0.000859 | 0.006597 | 72.789 | Yes |
| rs394353 | 19 | 45367473 | G/A | 0.075982 | 0.010782 | -0.054851 | 0.021626 | -0.017648 | 0.019643 | 0.000871 | 0.003417 | -0.012583 | 0.006779 | 0.010284 | 0.006139 | 49.662 | Yes |
| rs429358 | 19 | 45411941 | C/T | 0.249871 | 0.013850 | 0.043345 | 0.028136 | -0.020927 | 0.026218 | 0.001784 | 0.004362 | 0.006334 | 0.008860 | -0.012865 | 0.008221 | 325.486 | Yes |
| rs7412 | 19 | 45412079 | T/C | -0.594515 | 0.018296 | -0.005659 | 0.037737 | -0.045700 | 0.034978 | -0.006356 | 0.005756 | 0.022655 | 0.011716 | -0.007782 | 0.010905 | 1055.877 | Yes |
| rs2207132 | 20 | 39142516 | A/G | 0.190220 | 0.027171 | -0.131188 | 0.053917 | 0.040206 | 0.051595 | 0.007384 | 0.008572 | 0.000857 | 0.016850 | -0.017111 | 0.016175 | 49.012 | Yes |

**Table S642:** Non-HDL cholesterol $\rightarrow$ Morningness (37 SNPs, 24 at the stricter selection threshold)

| | | | | Exposure | | | | | | Outcome | | | | | | | |
|---|---|---|---|---|---|---|---|---|---|---|---|---|---|---|---|---|---|
| SNP | Chr | Position (bp) | EA/OA | $\hat{\gamma}_o$ | SE | $\hat{\gamma}_f$ | SE | $\hat{\gamma}_m$ | SE | $\hat{\beta}_o$ | SE | $\hat{\beta}_f$ | SE | $\hat{\beta}_m$ | SE | $F$ | Strict |
| rs77054090 | 1 | 30757968 | A/G | -0.124099 | 0.026277 | 0.190887 | 0.052958 | 0.035355 | 0.048820 | -0.024955 | 0.026025 | 0.042528 | 0.052341 | 0.017940 | 0.048276 | 22.304 | No |
| rs11591147 | 1 | 55505647 | T/G | -0.534955 | 0.038307 | 0.091616 | 0.080604 | 0.000843 | 0.076843 | -0.017123 | 0.037958 | -0.066489 | 0.079196 | 0.079992 | 0.075304 | 195.020 | Yes |
| rs12740374 | 1 | 109817590 | T/G | -0.151554 | 0.012005 | -0.045952 | 0.024528 | 0.009833 | 0.023050 | 0.006091 | 0.011902 | -0.041148 | 0.024146 | 0.029440 | 0.022685 | 159.371 | Yes |
| rs557933 | 1 | 234853268 | C/A | 0.062241 | 0.010750 | -0.020164 | 0.021865 | -0.011960 | 0.019857 | 0.020842 | 0.010702 | -0.004374 | 0.021505 | -0.034892 | 0.019446 | 33.522 | Yes |
| rs693 | 2 | 21232195 | A/G | 0.107605 | 0.010096 | -0.001668 | 0.020458 | -0.000595 | 0.019091 | -0.000545 | 0.009974 | 0.005614 | 0.020148 | -0.003760 | 0.018767 | 113.597 | Yes |
| rs1260326 | 2 | 27730940 | C/T | -0.051151 | 0.010288 | -0.025181 | 0.020881 | 0.013902 | 0.019475 | -0.007856 | 0.010188 | 0.006032 | 0.020556 | 0.007616 | 0.019085 | 24.720 | No |
| rs41360247 | 2 | 44073656 | C/T | -0.118726 | 0.020727 | -0.065850 | 0.042640 | 0.031619 | 0.040045 | 0.022457 | 0.020435 | -0.008010 | 0.042073 | -0.042963 | 0.039182 | 32.811 | Yes |
| rs2430386 | 2 | 63178111 | T/C | 0.053393 | 0.010623 | -0.059297 | 0.021467 | -0.003979 | 0.019631 | -0.002248 | 0.010569 | 0.016234 | 0.021215 | -0.015851 | 0.019351 | 25.262 | No |
| rs1020526 | 4 | 66202712 | C/T | 0.051396 | 0.010676 | -0.046239 | 0.021244 | -0.045896 | 0.019444 | -0.007696 | 0.010621 | 0.006258 | 0.020952 | 0.016771 | 0.019115 | 23.176 | No |
| rs12916 | 5 | 74656539 | C/T | 0.086763 | 0.010336 | -0.008921 | 0.020842 | -0.000029 | 0.019493 | 0.017242 | 0.010223 | -0.012370 | 0.020525 | -0.013696 | 0.019168 | 70.463 | Yes |
| rs11134525 | 5 | 156480648 | T/A | 0.082328 | 0.011024 | -0.081562 | 0.022290 | 0.007726 | 0.020399 | 0.022499 | 0.010948 | -0.034486 | 0.021947 | -0.015311 | 0.020024 | 55.772 | Yes |
| rs2040748 | 6 | 31243785 | T/G | 0.073502 | 0.012859 | -0.009288 | 0.026129 | -0.071525 | 0.024088 | 0.022544 | 0.012759 | -0.000442 | 0.025775 | -0.036195 | 0.023724 | 32.673 | Yes |
| rs11753995 | 6 | 160575366 | A/G | 0.073938 | 0.013737 | -0.025252 | 0.027847 | -0.024202 | 0.025657 | 0.022918 | 0.013627 | -0.016878 | 0.027461 | -0.023159 | 0.025213 | 28.970 | No |
| rs74617384 | 6 | 160997118 | T/A | 0.136090 | 0.018381 | 0.015448 | 0.036804 | -0.025823 | 0.034342 | 0.019136 | 0.018179 | -0.019650 | 0.036309 | -0.011777 | 0.033766 | 54.817 | Yes |
| rs983309 | 8 | 9177732 | G/T | 0.071566 | 0.015571 | -0.019011 | 0.031384 | -0.031486 | 0.029483 | 0.014171 | 0.015351 | -0.041038 | 0.030847 | 0.008801 | 0.028919 | 21.124 | No |
| rs2081687 | 8 | 59388565 | C/T | -0.061182 | 0.010721 | 0.050694 | 0.021659 | -0.008044 | 0.020175 | -0.010274 | 0.010596 | 0.004063 | 0.021335 | 0.014108 | 0.019867 | 32.567 | Yes |
| rs6982502 | 8 | 126479362 | T/C | -0.082872 | 0.010056 | 0.052132 | 0.020560 | -0.039720 | 0.019211 | -0.022585 | 0.009938 | 0.025589 | 0.020176 | 0.014864 | 0.018819 | 67.915 | Yes |
| rs2254819 | 9 | 107666414 | C/T | -0.052062 | 0.010073 | 0.063226 | 0.020432 | -0.006976 | 0.018916 | -0.004778 | 0.009960 | 0.010813 | 0.020110 | 0.001184 | 0.018606 | 26.713 | No |
| rs635634 | 9 | 136155000 | T/C | 0.099374 | 0.013039 | -0.022427 | 0.026373 | -0.010540 | 0.024736 | -0.008989 | 0.012877 | 0.015838 | 0.025905 | 0.003270 | 0.024293 | 58.084 | Yes |

**Table S642:** Non-HDL cholesterol $\rightarrow$ Morningness (37 SNPs, 24 at the stricter selection threshold) (continued)

| | | | | Exposure | | | | | | Outcome | | | | | | | |
|---|---|---|---|---|---|---|---|---|---|---|---|---|---|---|---|---|---|
| SNP | Chr | Position (bp) | EA/OA | $\hat{\gamma}_o$ | SE | $\hat{\gamma}_f$ | SE | $\hat{\gamma}_m$ | SE | $\hat{\beta}_o$ | SE | $\hat{\beta}_f$ | SE | $\hat{\beta}_m$ | SE | $F$ | Strict |
| rs174535 | 11 | 61551356 | C/T | -0.048767 | 0.010563 | -0.018356 | 0.021287 | 0.031691 | 0.019802 | 0.003614 | 0.010453 | -0.018651 | 0.020974 | 0.000718 | 0.019464 | 21.315 | No |
| rs11604424 | 11 | 116651115 | T/C | -0.083335 | 0.012959 | 0.031092 | 0.026308 | -0.003560 | 0.024222 | -0.000129 | 0.012848 | 0.033032 | 0.026057 | -0.030664 | 0.023896 | 41.353 | Yes |
| rs73632737 | 11 | 126226775 | C/G | 0.092602 | 0.019340 | -0.010246 | 0.037957 | -0.028165 | 0.035560 | -0.003599 | 0.019111 | -0.002201 | 0.037375 | 0.006251 | 0.034947 | 22.926 | No |
| rs11158871 | 14 | 71091142 | T/C | -0.054319 | 0.011401 | 0.032524 | 0.023076 | 0.036829 | 0.020930 | -0.004347 | 0.011327 | 0.004961 | 0.022729 | 0.013205 | 0.020557 | 22.700 | No |
| rs2287997 | 16 | 72140553 | A/G | 0.092781 | 0.013321 | -0.033082 | 0.027182 | -0.013591 | 0.025449 | -0.002829 | 0.013193 | -0.018908 | 0.026734 | 0.037815 | 0.024916 | 48.511 | Yes |
| rs11079784 | 17 | 45702280 | C/T | -0.052492 | 0.010044 | 0.013564 | 0.020380 | 0.023454 | 0.019037 | 0.001532 | 0.009913 | -0.010485 | 0.019999 | 0.007840 | 0.018666 | 27.313 | No |
| rs77542162 | 17 | 67081278 | G/A | 0.188305 | 0.033340 | 0.001264 | 0.065288 | -0.027366 | 0.062250 | 0.002515 | 0.032501 | 0.016008 | 0.064123 | -0.040065 | 0.061185 | 31.900 | Yes |
| rs11668477 | 19 | 11195030 | G/A | -0.152014 | 0.012327 | -0.013635 | 0.024729 | 0.034372 | 0.023169 | 0.004726 | 0.012188 | -0.036214 | 0.024412 | 0.018938 | 0.022861 | 152.073 | Yes |
| rs2738447 | 19 | 11227480 | C/A | 0.063867 | 0.010708 | -0.008607 | 0.021704 | 0.006983 | 0.019826 | -0.015502 | 0.010656 | -0.005274 | 0.021392 | 0.036226 | 0.019494 | 35.574 | Yes |
| rs56255430 | 19 | 19477877 | C/A | -0.138186 | 0.018357 | 0.012213 | 0.037110 | 0.013793 | 0.034439 | -0.056953 | 0.018129 | 0.034709 | 0.036719 | 0.089392 | 0.034058 | 56.666 | Yes |
| rs2651106 | 19 | 35440959 | G/A | -0.055104 | 0.011513 | 0.068019 | 0.023351 | 0.038334 | 0.021359 | 0.009755 | 0.011436 | 0.015884 | 0.023010 | -0.028406 | 0.020929 | 22.908 | No |
| rs2965157 | 19 | 45176340 | C/T | -0.260131 | 0.029112 | -0.030956 | 0.058931 | -0.012280 | 0.054277 | -0.018181 | 0.028841 | -0.038435 | 0.058735 | 0.067398 | 0.053852 | 79.844 | Yes |
| rs2927437 | 19 | 45241638 | G/A | -0.059587 | 0.012764 | 0.029905 | 0.025359 | -0.041283 | 0.023677 | 0.000221 | 0.012623 | -0.001253 | 0.025044 | -0.011232 | 0.023392 | 21.794 | No |
| rs4803759 | 19 | 45327459 | C/T | 0.098003 | 0.011487 | 0.000575 | 0.023200 | -0.002352 | 0.021168 | 0.012473 | 0.011412 | -0.041985 | 0.022909 | 0.021610 | 0.020849 | 72.789 | Yes |
| rs394353 | 19 | 45367473 | G/A | 0.075982 | 0.010782 | -0.054851 | 0.021626 | -0.017648 | 0.019643 | -0.011466 | 0.010732 | 0.025481 | 0.021319 | -0.006055 | 0.019316 | 49.662 | Yes |
| rs429358 | 19 | 45411941 | C/T | 0.249871 | 0.013850 | 0.043345 | 0.028136 | -0.020927 | 0.026218 | 0.027011 | 0.013712 | -0.009768 | 0.027806 | -0.017490 | 0.025864 | 325.486 | Yes |
| rs7412 | 19 | 45412079 | T/C | -0.594515 | 0.018296 | -0.005659 | 0.037737 | -0.045700 | 0.034978 | -0.014563 | 0.018123 | 0.015403 | 0.037111 | -0.003044 | 0.034448 | 1055.877 | Yes |
| rs2207132 | 20 | 39142516 | A/G | 0.190220 | 0.027171 | -0.131188 | 0.053917 | 0.040206 | 0.051595 | 0.018342 | 0.026887 | -0.124895 | 0.052997 | 0.106190 | 0.050948 | 49.012 | Yes |

**Table S643:** Non-HDL cholesterol → Myopia (37 SNPs, 24 at the stricter selection threshold)

| | | | | Exposure | | | | | | Outcome | | | | | | | |
|---|---|---|---|---|---|---|---|---|---|---|---|---|---|---|---|---|---|
| SNP | Chr | Position (bp) | EA/OA | $\hat{\gamma}_o$ | SE | $\hat{\gamma}_f$ | SE | $\hat{\gamma}_m$ | SE | $\hat{\beta}_o$ | SE | $\hat{\beta}_f$ | SE | $\hat{\beta}_m$ | SE | $F$ | Strict |
| rs77054090 | 1 | 30757968 | A/G | -0.124099 | 0.026277 | 0.190887 | 0.052958 | 0.035355 | 0.048820 | -0.006891 | 0.019219 | -0.026707 | 0.034097 | 0.039160 | 0.031303 | 22.304 | No |
| rs11591147 | 1 | 55505647 | T/G | -0.534955 | 0.038307 | 0.091616 | 0.080604 | 0.000843 | 0.076843 | 0.017712 | 0.026840 | 0.032429 | 0.049807 | -0.059584 | 0.047032 | 195.020 | Yes |
| rs12740374 | 1 | 109817590 | T/G | -0.151554 | 0.012005 | -0.045952 | 0.024528 | 0.009833 | 0.023050 | -0.000794 | 0.008877 | -0.000478 | 0.015696 | 0.000902 | 0.014590 | 159.371 | Yes |
| rs557933 | 1 | 234853268 | C/A | 0.062241 | 0.010750 | -0.020164 | 0.021865 | -0.011960 | 0.019857 | -0.014395 | 0.007957 | 0.009090 | 0.014072 | 0.008913 | 0.012443 | 33.522 | Yes |
| rs693 | 2 | 21232195 | A/G | 0.107605 | 0.010096 | -0.001668 | 0.020458 | -0.000595 | 0.019091 | -0.005723 | 0.007398 | 0.008225 | 0.013142 | 0.005785 | 0.011991 | 113.597 | Yes |
| rs1260326 | 2 | 27730940 | C/T | -0.051151 | 0.010288 | -0.025181 | 0.020881 | 0.013902 | 0.019475 | -0.001706 | 0.007550 | -0.007175 | 0.013360 | 0.000499 | 0.012251 | 24.720 | No |
| rs41360247 | 2 | 44073656 | C/T | -0.118726 | 0.020727 | -0.065850 | 0.042640 | 0.031619 | 0.040045 | -0.006330 | 0.015187 | 0.019266 | 0.027435 | -0.003700 | 0.025638 | 32.811 | Yes |
| rs2430386 | 2 | 63178111 | T/C | 0.053393 | 0.010623 | -0.059297 | 0.021467 | -0.003979 | 0.019631 | 0.007855 | 0.007798 | -0.003898 | 0.013884 | -0.010155 | 0.012460 | 25.262 | No |
| rs1020526 | 4 | 66202712 | C/T | 0.051396 | 0.010676 | -0.046239 | 0.021244 | -0.045896 | 0.019444 | -0.002904 | 0.007858 | 0.002323 | 0.013650 | 0.000452 | 0.012254 | 23.176 | No |
| rs12916 | 5 | 74656539 | C/T | 0.086763 | 0.010336 | -0.008921 | 0.020842 | -0.000029 | 0.019493 | -0.005698 | 0.007598 | 0.011631 | 0.013292 | -0.004917 | 0.012258 | 70.463 | Yes |
| rs11134525 | 5 | 156480648 | T/A | 0.082328 | 0.011024 | -0.081562 | 0.022290 | 0.007726 | 0.020399 | 0.004685 | 0.008178 | -0.012072 | 0.014510 | 0.004571 | 0.012959 | 55.772 | Yes |
| rs2040748 | 6 | 31243785 | T/G | 0.073502 | 0.012859 | -0.009288 | 0.026129 | -0.071525 | 0.024088 | 0.002129 | 0.009554 | -0.007194 | 0.016765 | -0.001812 | 0.015145 | 32.673 | Yes |
| rs11753995 | 6 | 160575366 | A/G | 0.073938 | 0.013737 | -0.025252 | 0.027847 | -0.024202 | 0.025657 | 0.009928 | 0.010078 | -0.024651 | 0.017789 | 0.002305 | 0.016104 | 28.970 | No |
| rs74617384 | 6 | 160997118 | T/A | 0.136090 | 0.018381 | 0.015448 | 0.036804 | -0.025823 | 0.034342 | -0.014580 | 0.013471 | 0.022289 | 0.023763 | 0.001575 | 0.022119 | 54.817 | Yes |
| rs983309 | 8 | 9177732 | G/T | 0.071566 | 0.015571 | -0.019011 | 0.031384 | -0.031486 | 0.029483 | 0.038548 | 0.011396 | -0.027637 | 0.020116 | -0.038340 | 0.018730 | 21.124 | No |
| rs2081687 | 8 | 59388565 | C/T | -0.061182 | 0.010721 | 0.050694 | 0.021659 | -0.008044 | 0.020175 | 0.002777 | 0.007791 | 0.003037 | 0.013892 | -0.009012 | 0.012809 | 32.567 | Yes |
| rs6982502 | 8 | 126479362 | T/C | -0.082872 | 0.010056 | 0.052132 | 0.020560 | -0.039720 | 0.019211 | 0.002550 | 0.007430 | 0.017202 | 0.013314 | -0.021734 | 0.012218 | 67.915 | Yes |
| rs2254819 | 9 | 107666414 | C/T | -0.052062 | 0.010073 | 0.063226 | 0.020432 | -0.006976 | 0.018916 | -0.000709 | 0.007359 | -0.003445 | 0.013072 | 0.003916 | 0.011933 | 26.713 | No |
| rs635634 | 9 | 136155000 | T/C | 0.099374 | 0.013039 | -0.022427 | 0.026373 | -0.010540 | 0.024736 | -0.021553 | 0.009488 | 0.026939 | 0.016853 | 0.010582 | 0.015637 | 58.084 | Yes |

**Table S643:** Non-HDL cholesterol → Myopia (37 SNPs, 24 at the stricter selection threshold) (continued)

| | | | | Exposure | | | | | | Outcome | | | | | | | |
|---|---|---|---|---|---|---|---|---|---|---|---|---|---|---|---|---|---|
| SNP | Chr | Position (bp) | EA/OA | $\hat{\gamma}_o$ | SE | $\hat{\gamma}_f$ | SE | $\hat{\gamma}_m$ | SE | $\hat{\beta}_o$ | SE | $\hat{\beta}_f$ | SE | $\hat{\beta}_m$ | SE | $F$ | Strict |
| rs174535 | 11 | 61551356 | C/T | -0.048767 | 0.010563 | -0.018356 | 0.021287 | 0.031691 | 0.019802 | 0.013220 | 0.007743 | -0.007734 | 0.013673 | -0.005221 | 0.012483 | 21.315 | No |
| rs11604424 | 11 | 116651115 | T/C | -0.083335 | 0.012959 | 0.031092 | 0.026308 | -0.003560 | 0.024222 | 0.002195 | 0.009606 | -0.019152 | 0.017044 | 0.004268 | 0.015273 | 41.353 | Yes |
| rs73632737 | 11 | 126226775 | C/G | 0.092602 | 0.019340 | -0.010246 | 0.037957 | -0.028165 | 0.035560 | -0.008178 | 0.014330 | 0.005445 | 0.024861 | 0.024801 | 0.022810 | 22.926 | No |
| rs11158871 | 14 | 71091142 | T/C | -0.054319 | 0.011401 | 0.032524 | 0.023076 | 0.036829 | 0.020930 | -0.009002 | 0.008370 | 0.008089 | 0.014806 | 0.008667 | 0.013185 | 22.700 | No |
| rs2287997 | 16 | 72140553 | A/G | 0.092781 | 0.013321 | -0.033082 | 0.027182 | -0.013591 | 0.025449 | 0.002518 | 0.009722 | 0.006308 | 0.017072 | -0.010884 | 0.015750 | 48.511 | Yes |
| rs11079784 | 17 | 45702280 | C/T | -0.052492 | 0.010044 | 0.013564 | 0.020380 | 0.023454 | 0.019037 | 0.009957 | 0.007336 | -0.013455 | 0.013068 | -0.006212 | 0.012068 | 27.313 | No |
| rs77542162 | 17 | 67081278 | G/A | 0.188305 | 0.033340 | 0.001264 | 0.065288 | -0.027366 | 0.062250 | -0.020201 | 0.023695 | 0.047878 | 0.041218 | -0.019909 | 0.039631 | 31.900 | Yes |
| rs11668477 | 19 | 11195030 | G/A | -0.152014 | 0.012327 | -0.013635 | 0.024729 | 0.034372 | 0.023169 | 0.002380 | 0.009019 | 0.001189 | 0.015735 | -0.008015 | 0.014706 | 152.073 | Yes |
| rs2738447 | 19 | 11227480 | C/A | 0.063867 | 0.010708 | -0.008607 | 0.021704 | 0.006983 | 0.019826 | 0.000330 | 0.007940 | 0.003066 | 0.014091 | -0.007026 | 0.012610 | 35.574 | Yes |
| rs56255430 | 19 | 19477877 | C/A | -0.138186 | 0.018357 | 0.012213 | 0.037110 | 0.013793 | 0.034439 | 0.007277 | 0.013352 | 0.007695 | 0.023465 | -0.011524 | 0.021467 | 56.666 | Yes |
| rs2651106 | 19 | 35440959 | G/A | -0.055104 | 0.011513 | 0.068019 | 0.023351 | 0.038334 | 0.021359 | -0.013356 | 0.008529 | 0.014740 | 0.015243 | 0.017124 | 0.013683 | 22.908 | No |
| rs2965157 | 19 | 45176340 | C/T | -0.260131 | 0.029112 | -0.030956 | 0.058931 | -0.012280 | 0.054277 | 0.034265 | 0.021641 | 0.005007 | 0.039166 | -0.063027 | 0.034291 | 79.844 | Yes |
| rs2927437 | 19 | 45241638 | G/A | -0.059587 | 0.012764 | 0.029905 | 0.025359 | -0.041283 | 0.023677 | -0.006468 | 0.009415 | 0.009034 | 0.016453 | -0.001462 | 0.015156 | 21.794 | No |
| rs4803759 | 19 | 45327459 | C/T | 0.098003 | 0.011487 | 0.000575 | 0.023200 | -0.002352 | 0.021168 | -0.002022 | 0.008472 | -0.018830 | 0.015011 | 0.024424 | 0.013369 | 72.789 | Yes |
| rs394353 | 19 | 45367473 | G/A | 0.075982 | 0.010782 | -0.054851 | 0.021626 | -0.017648 | 0.019643 | -0.002767 | 0.008001 | 0.000439 | 0.014024 | 0.005171 | 0.012452 | 49.662 | Yes |
| rs429358 | 19 | 45411941 | C/T | 0.249871 | 0.013850 | 0.043345 | 0.028136 | -0.020927 | 0.026218 | -0.016079 | 0.010148 | 0.025637 | 0.018066 | -0.000850 | 0.016663 | 325.486 | Yes |
| rs7412 | 19 | 45412079 | T/C | -0.594515 | 0.018296 | -0.005659 | 0.037737 | -0.045700 | 0.034978 | -0.019932 | 0.013533 | 0.039360 | 0.023885 | 0.003435 | 0.021847 | 1055.877 | Yes |
| rs2207132 | 20 | 39142516 | A/G | 0.190220 | 0.027171 | -0.131188 | 0.053917 | 0.040206 | 0.051595 | 0.036848 | 0.019350 | -0.048691 | 0.033853 | -0.014760 | 0.032284 | 49.012 | Yes |

**Table S644:** Non-HDL cholesterol $\rightarrow$ Neuroticism (37 SNPs, 24 at the stricter selection threshold)

| | | | | Exposure | | | | | | Outcome | | | | | | | |
|---|---|---|---|---|---|---|---|---|---|---|---|---|---|---|---|---|---|
| SNP | Chr | Position (bp) | EA/OA | $\hat{\gamma}_o$ | SE | $\hat{\gamma}_f$ | SE | $\hat{\gamma}_m$ | SE | $\hat{\beta}_o$ | SE | $\hat{\beta}_f$ | SE | $\hat{\beta}_m$ | SE | $F$ | Strict |
| rs77054090 | 1 | 30757968 | A/G | -0.124099 | 0.026277 | 0.190887 | 0.052958 | 0.035355 | 0.048820 | -0.011583 | 0.028652 | 0.029059 | 0.056113 | 0.006173 | 0.051408 | 22.304 | No |
| rs11591147 | 1 | 55505647 | T/G | -0.534955 | 0.038307 | 0.091616 | 0.080604 | 0.000843 | 0.076843 | -0.045365 | 0.042265 | 0.059083 | 0.087854 | -0.007462 | 0.084068 | 195.020 | Yes |
| rs12740374 | 1 | 109817590 | T/G | -0.151554 | 0.012005 | -0.045952 | 0.024528 | 0.009833 | 0.023050 | -0.005099 | 0.013132 | 0.003558 | 0.026407 | 0.011784 | 0.024705 | 159.371 | Yes |
| rs557933 | 1 | 234853268 | C/A | 0.062241 | 0.010750 | -0.020164 | 0.021865 | -0.011960 | 0.019857 | 0.006049 | 0.011820 | 0.036085 | 0.023477 | -0.040183 | 0.021152 | 33.522 | Yes |
| rs693 | 2 | 21232195 | A/G | 0.107605 | 0.010096 | -0.001668 | 0.020458 | -0.000595 | 0.019091 | -0.008979 | 0.011008 | 0.026300 | 0.021903 | -0.016063 | 0.020367 | 113.597 | Yes |
| rs1260326 | 2 | 27730940 | C/T | -0.051151 | 0.010288 | -0.025181 | 0.020881 | 0.013902 | 0.019475 | -0.012477 | 0.011238 | -0.010340 | 0.022393 | 0.032235 | 0.020736 | 24.720 | No |
| rs41360247 | 2 | 44073656 | C/T | -0.118726 | 0.020727 | -0.065850 | 0.042640 | 0.031619 | 0.040045 | 0.024409 | 0.022358 | -0.073046 | 0.045475 | 0.031326 | 0.042420 | 32.811 | Yes |
| rs2430386 | 2 | 63178111 | T/C | 0.053393 | 0.010623 | -0.059297 | 0.021467 | -0.003979 | 0.019631 | -0.007274 | 0.011634 | 0.019020 | 0.023157 | -0.009866 | 0.021069 | 25.262 | No |
| rs1020526 | 4 | 66202712 | C/T | 0.051396 | 0.010676 | -0.046239 | 0.021244 | -0.045896 | 0.019444 | 0.012390 | 0.011685 | 0.002099 | 0.022882 | -0.019017 | 0.020860 | 23.176 | No |
| rs12916 | 5 | 74656539 | C/T | 0.086763 | 0.010336 | -0.008921 | 0.020842 | -0.000029 | 0.019493 | 0.001037 | 0.011252 | -0.020455 | 0.022361 | 0.025601 | 0.020936 | 70.463 | Yes |
| rs11134525 | 5 | 156480648 | T/A | 0.082328 | 0.011024 | -0.081562 | 0.022290 | 0.007726 | 0.020399 | -0.001490 | 0.012066 | -0.031698 | 0.024052 | 0.041810 | 0.021829 | 55.772 | Yes |
| rs2040748 | 6 | 31243785 | T/G | 0.073502 | 0.012859 | -0.009288 | 0.026129 | -0.071525 | 0.024088 | 0.000745 | 0.014051 | 0.008373 | 0.027968 | 0.011120 | 0.025719 | 32.673 | Yes |
| rs11753995 | 6 | 160575366 | A/G | 0.073938 | 0.013737 | -0.025252 | 0.027847 | -0.024202 | 0.025657 | 0.001672 | 0.015041 | -0.028885 | 0.029712 | 0.018384 | 0.027219 | 28.970 | No |
| rs74617384 | 6 | 160997118 | T/A | 0.136090 | 0.018381 | 0.015448 | 0.036804 | -0.025823 | 0.034342 | -0.016842 | 0.020082 | -0.022195 | 0.039794 | 0.041950 | 0.036810 | 54.817 | Yes |
| rs983309 | 8 | 9177732 | G/T | 0.071566 | 0.015571 | -0.019011 | 0.031384 | -0.031486 | 0.029483 | 0.048895 | 0.017011 | -0.035822 | 0.033807 | -0.023277 | 0.031571 | 21.124 | No |
| rs2081687 | 8 | 59388565 | C/T | -0.061182 | 0.010721 | 0.050694 | 0.021659 | -0.008044 | 0.020175 | -0.000183 | 0.011681 | -0.001246 | 0.023218 | 0.002416 | 0.021576 | 32.567 | Yes |
| rs6982502 | 8 | 126479362 | T/C | -0.082872 | 0.010056 | 0.052132 | 0.020560 | -0.039720 | 0.019211 | 0.000071 | 0.010942 | 0.027793 | 0.022023 | -0.025977 | 0.020515 | 67.915 | Yes |
| rs2254819 | 9 | 107666414 | C/T | -0.052062 | 0.010073 | 0.063226 | 0.020432 | -0.006976 | 0.018916 | -0.002246 | 0.010998 | 0.016537 | 0.021910 | -0.017451 | 0.020190 | 26.713 | No |
| rs635634 | 9 | 136155000 | T/C | 0.099374 | 0.013039 | -0.022427 | 0.026373 | -0.010540 | 0.024736 | 0.000900 | 0.014178 | -0.014997 | 0.028387 | 0.009210 | 0.026476 | 58.084 | Yes |

**Table S644:** Non-HDL cholesterol → Neuroticism (37 SNPs, 24 at the stricter selection threshold) (continued)

| | | | | Exposure | | | | | | Outcome | | | | | | | |
|---|---|---|---|---|---|---|---|---|---|---|---|---|---|---|---|---|---|
| SNP | Chr | Position (bp) | EA/OA | $\hat{\gamma}_o$ | SE | $\hat{\gamma}_f$ | SE | $\hat{\gamma}_m$ | SE | $\hat{\beta}_o$ | SE | $\hat{\beta}_f$ | SE | $\hat{\beta}_m$ | SE | $F$ | Strict |
| rs174535 | 11 | 61551356 | C/T | -0.048767 | 0.010563 | -0.018356 | 0.021287 | 0.031691 | 0.019802 | 0.006110 | 0.011557 | 0.023652 | 0.022986 | -0.028550 | 0.021258 | 21.315 | No |
| rs11604424 | 11 | 116651115 | T/C | -0.083335 | 0.012959 | 0.031092 | 0.026308 | -0.003560 | 0.024222 | -0.004314 | 0.014190 | 0.015326 | 0.028519 | 0.002984 | 0.025991 | 41.353 | Yes |
| rs73632737 | 11 | 126226775 | C/G | 0.092602 | 0.019340 | -0.010246 | 0.037957 | -0.028165 | 0.035560 | -0.001962 | 0.021035 | -0.001073 | 0.040823 | 0.003231 | 0.037981 | 22.926 | No |
| rs11158871 | 14 | 71091142 | T/C | -0.054319 | 0.011401 | 0.032524 | 0.023076 | 0.036829 | 0.020930 | 0.011910 | 0.012468 | -0.022406 | 0.024789 | 0.004840 | 0.022368 | 22.700 | No |
| rs2287997 | 16 | 72140553 | A/G | 0.092781 | 0.013321 | -0.033082 | 0.027182 | -0.013591 | 0.025449 | 0.022356 | 0.014569 | 0.000017 | 0.029050 | -0.042838 | 0.027163 | 48.511 | Yes |
| rs11079784 | 17 | 45702280 | C/T | -0.052492 | 0.010044 | 0.013564 | 0.020380 | 0.023454 | 0.019037 | -0.010532 | 0.010937 | 0.018116 | 0.021763 | 0.001110 | 0.020282 | 27.313 | No |
| rs77542162 | 17 | 67081278 | G/A | 0.188305 | 0.033340 | 0.001264 | 0.065288 | -0.027366 | 0.062250 | -0.052063 | 0.035699 | 0.056757 | 0.069966 | 0.027281 | 0.067177 | 31.900 | Yes |
| rs11668477 | 19 | 11195030 | G/A | -0.152014 | 0.012327 | -0.013635 | 0.024729 | 0.034372 | 0.023169 | 0.019504 | 0.013452 | -0.014550 | 0.026654 | -0.025991 | 0.024855 | 152.073 | Yes |
| rs2738447 | 19 | 11227480 | C/A | 0.063867 | 0.010708 | -0.008607 | 0.021704 | 0.006983 | 0.019826 | 0.000980 | 0.011766 | -0.003299 | 0.023411 | -0.001086 | 0.021217 | 35.574 | Yes |
| rs56255430 | 19 | 19477877 | C/A | -0.138186 | 0.018357 | 0.012213 | 0.037110 | 0.013793 | 0.034439 | -0.016916 | 0.019948 | 0.037019 | 0.039981 | -0.004837 | 0.037362 | 56.666 | Yes |
| rs2651106 | 19 | 35440959 | G/A | -0.055104 | 0.011513 | 0.068019 | 0.023351 | 0.038334 | 0.021359 | -0.001158 | 0.012609 | -0.037599 | 0.024973 | 0.044663 | 0.022698 | 22.908 | No |
| rs2965157 | 19 | 45176340 | C/T | -0.260131 | 0.029112 | -0.030956 | 0.058931 | -0.012280 | 0.054277 | 0.050877 | 0.031910 | 0.012298 | 0.064212 | -0.099772 | 0.058965 | 79.844 | Yes |
| rs2927437 | 19 | 45241638 | G/A | -0.059587 | 0.012764 | 0.029905 | 0.025359 | -0.041283 | 0.023677 | 0.006385 | 0.013899 | 0.005143 | 0.027330 | -0.020935 | 0.025436 | 21.794 | No |
| rs4803759 | 19 | 45327459 | C/T | 0.098003 | 0.011487 | 0.000575 | 0.023200 | -0.002352 | 0.021168 | -0.016986 | 0.012552 | -0.024141 | 0.025119 | 0.065440 | 0.022832 | 72.789 | Yes |
| rs394353 | 19 | 45367473 | G/A | 0.075982 | 0.010782 | -0.054851 | 0.021626 | -0.017648 | 0.019643 | 0.002760 | 0.011839 | 0.020100 | 0.023266 | -0.020074 | 0.021021 | 49.662 | Yes |
| rs429358 | 19 | 45411941 | C/T | 0.249871 | 0.013850 | 0.043345 | 0.028136 | -0.020927 | 0.026218 | -0.015655 | 0.015096 | 0.047724 | 0.030362 | -0.022092 | 0.028250 | 325.486 | Yes |
| rs7412 | 19 | 45412079 | T/C | -0.594515 | 0.018296 | -0.005659 | 0.037737 | -0.045700 | 0.034978 | 0.030935 | 0.020081 | -0.009883 | 0.040678 | -0.023595 | 0.037664 | 1055.877 | Yes |
| rs2207132 | 20 | 39142516 | A/G | 0.190220 | 0.027171 | -0.131188 | 0.053917 | 0.040206 | 0.051595 | -0.004534 | 0.029654 | 0.095841 | 0.057972 | -0.093032 | 0.055364 | 49.012 | Yes |

**Table S645:** Non-HDL cholesterol $\rightarrow$ Number of children (37 SNPs, 24 at the stricter selection threshold)

| | | | | Exposure | | | | | | Outcome | | | | | | | |
|---|---|---|---|---|---|---|---|---|---|---|---|---|---|---|---|---|---|
| SNP | Chr | Position (bp) | EA/OA | $\hat{\gamma}_o$ | SE | $\hat{\gamma}_f$ | SE | $\hat{\gamma}_m$ | SE | $\hat{\beta}_o$ | SE | $\hat{\beta}_f$ | SE | $\hat{\beta}_m$ | SE | $F$ | Strict |
| rs77054090 | 1 | 30757968 | A/G | -0.124099 | 0.026277 | 0.190887 | 0.052958 | 0.035355 | 0.048820 | 0.046604 | 0.025776 | -0.083784 | 0.051879 | -0.004908 | 0.047804 | 22.304 | No |
| rs11591147 | 1 | 55505647 | T/G | -0.534955 | 0.038307 | 0.091616 | 0.080604 | 0.000843 | 0.076843 | -0.009341 | 0.037576 | 0.066954 | 0.078450 | -0.047313 | 0.074603 | 195.020 | Yes |
| rs12740374 | 1 | 109817590 | T/G | -0.151554 | 0.012005 | -0.045952 | 0.024528 | 0.009833 | 0.023050 | 0.009261 | 0.011789 | -0.027610 | 0.023929 | 0.006700 | 0.022481 | 159.371 | Yes |
| rs557933 | 1 | 234853268 | C/A | 0.062241 | 0.010750 | -0.020164 | 0.021865 | -0.011960 | 0.019857 | 0.008315 | 0.010595 | -0.001617 | 0.021307 | -0.014399 | 0.019270 | 33.522 | Yes |
| rs693 | 2 | 21232195 | A/G | 0.107605 | 0.010096 | -0.001668 | 0.020458 | -0.000595 | 0.019091 | 0.009813 | 0.009876 | -0.051427 | 0.019984 | 0.020637 | 0.018615 | 113.597 | Yes |
| rs1260326 | 2 | 27730940 | C/T | -0.051151 | 0.010288 | -0.025181 | 0.020881 | 0.013902 | 0.019475 | -0.022063 | 0.010089 | -0.008875 | 0.020376 | 0.051736 | 0.018918 | 24.720 | No |
| rs41360247 | 2 | 44073656 | C/T | -0.118726 | 0.020727 | -0.065850 | 0.042640 | 0.031619 | 0.040045 | 0.038240 | 0.020241 | 0.025875 | 0.041729 | -0.087801 | 0.038883 | 32.811 | Yes |
| rs2430386 | 2 | 63178111 | T/C | 0.053393 | 0.010623 | -0.059297 | 0.021467 | -0.003979 | 0.019631 | -0.006086 | 0.010459 | 0.006632 | 0.021024 | 0.009044 | 0.019183 | 25.262 | No |
| rs1020526 | 4 | 66202712 | C/T | 0.051396 | 0.010676 | -0.046239 | 0.021244 | -0.045896 | 0.019444 | 0.009383 | 0.010514 | -0.046098 | 0.020777 | 0.030433 | 0.018961 | 23.176 | No |
| rs12916 | 5 | 74656539 | C/T | 0.086763 | 0.010336 | -0.008921 | 0.020842 | -0.000029 | 0.019493 | -0.013122 | 0.010118 | 0.027081 | 0.020353 | 0.010423 | 0.019009 | 70.463 | Yes |
| rs11134525 | 5 | 156480648 | T/A | 0.082328 | 0.011024 | -0.081562 | 0.022290 | 0.007726 | 0.020399 | 0.001632 | 0.010838 | 0.006827 | 0.021759 | -0.016182 | 0.019849 | 55.772 | Yes |
| rs2040748 | 6 | 31243785 | T/G | 0.073502 | 0.012859 | -0.009288 | 0.026129 | -0.071525 | 0.024088 | -0.014612 | 0.012628 | 0.038320 | 0.025554 | -0.006487 | 0.023516 | 32.673 | Yes |
| rs11753995 | 6 | 160575366 | A/G | 0.073938 | 0.013737 | -0.025252 | 0.027847 | -0.024202 | 0.025657 | -0.002271 | 0.013486 | -0.028026 | 0.027241 | 0.030137 | 0.025008 | 28.970 | No |
| rs74617384 | 6 | 160997118 | T/A | 0.136090 | 0.018381 | 0.015448 | 0.036804 | -0.025823 | 0.034342 | 0.018940 | 0.017982 | 0.018929 | 0.035972 | -0.064917 | 0.033456 | 54.817 | Yes |
| rs983309 | 8 | 9177732 | G/T | 0.071566 | 0.015571 | -0.019011 | 0.031384 | -0.031486 | 0.029483 | -0.002460 | 0.015195 | -0.038019 | 0.030573 | 0.036404 | 0.028661 | 21.124 | No |
| rs2081687 | 8 | 59388565 | C/T | -0.061182 | 0.010721 | 0.050694 | 0.021659 | -0.008044 | 0.020175 | -0.001107 | 0.010493 | -0.015380 | 0.021153 | 0.014941 | 0.019698 | 32.567 | Yes |
| rs6982502 | 8 | 126479362 | T/C | -0.082872 | 0.010056 | 0.052132 | 0.020560 | -0.039720 | 0.019211 | 0.008394 | 0.009842 | -0.023583 | 0.019987 | 0.007619 | 0.018641 | 67.915 | Yes |
| rs2254819 | 9 | 107666414 | C/T | -0.052062 | 0.010073 | 0.063226 | 0.020432 | -0.006976 | 0.018916 | -0.008813 | 0.009863 | 0.010544 | 0.019929 | 0.009065 | 0.018434 | 26.713 | No |
| rs635634 | 9 | 136155000 | T/C | 0.099374 | 0.013039 | -0.022427 | 0.026373 | -0.010540 | 0.024736 | -0.005500 | 0.012755 | -0.021716 | 0.025690 | 0.016726 | 0.024096 | 58.084 | Yes |

**Table S645:** Non-HDL cholesterol $\rightarrow$ Number of children (37 SNPs, 24 at the stricter selection threshold) (continued)

| | | | | Exposure | | | | | | Outcome | | | | | | | |
|---|---|---|---|---|---|---|---|---|---|---|---|---|---|---|---|---|---|
| SNP | Chr | Position (bp) | EA/OA | $\hat{\gamma}_o$ | SE | $\hat{\gamma}_f$ | SE | $\hat{\gamma}_m$ | SE | $\hat{\beta}_o$ | SE | $\hat{\beta}_f$ | SE | $\hat{\beta}_m$ | SE | $F$ | Strict |
| rs174535 | 11 | 61551356 | C/T | -0.048767 | 0.010563 | -0.018356 | 0.021287 | 0.031691 | 0.019802 | -0.003794 | 0.010353 | 0.004569 | 0.020779 | -0.021849 | 0.019279 | 21.315 | No |
| rs11604424 | 11 | 116651115 | T/C | -0.083335 | 0.012959 | 0.031092 | 0.026308 | -0.003560 | 0.024222 | -0.007199 | 0.012719 | 0.013253 | 0.025834 | -0.004948 | 0.023683 | 41.353 | Yes |
| rs73632737 | 11 | 126226775 | C/G | 0.092602 | 0.019340 | -0.010246 | 0.037957 | -0.028165 | 0.035560 | -0.041371 | 0.018926 | 0.025326 | 0.037055 | 0.053515 | 0.034641 | 22.926 | No |
| rs11158871 | 14 | 71091142 | T/C | -0.054319 | 0.011401 | 0.032524 | 0.023076 | 0.036829 | 0.020930 | -0.001360 | 0.011215 | 0.007506 | 0.022517 | -0.011786 | 0.020368 | 22.700 | No |
| rs2287997 | 16 | 72140553 | A/G | 0.092781 | 0.013321 | -0.033082 | 0.027182 | -0.013591 | 0.025449 | -0.009741 | 0.013065 | 0.036065 | 0.026486 | -0.020688 | 0.024693 | 48.511 | Yes |
| rs11079784 | 17 | 45702280 | C/T | -0.052492 | 0.010044 | 0.013564 | 0.020380 | 0.023454 | 0.019037 | 0.004618 | 0.009818 | 0.007390 | 0.019826 | -0.024466 | 0.018509 | 27.313 | No |
| rs77542162 | 17 | 67081278 | G/A | 0.188305 | 0.033340 | 0.001264 | 0.065288 | -0.027366 | 0.062250 | 0.084827 | 0.032196 | -0.103371 | 0.063549 | -0.050368 | 0.060719 | 31.900 | Yes |
| rs11668477 | 19 | 11195030 | G/A | -0.152014 | 0.012327 | -0.013635 | 0.024729 | 0.034372 | 0.023169 | 0.012252 | 0.012074 | -0.059032 | 0.024203 | 0.028475 | 0.022654 | 152.073 | Yes |
| rs2738447 | 19 | 11227480 | C/A | 0.063867 | 0.010708 | -0.008607 | 0.021704 | 0.006983 | 0.019826 | -0.003856 | 0.010548 | 0.012788 | 0.021198 | 0.002358 | 0.019316 | 35.574 | Yes |
| rs56255430 | 19 | 19477877 | C/A | -0.138186 | 0.018357 | 0.012213 | 0.037110 | 0.013793 | 0.034439 | -0.012560 | 0.017970 | -0.028642 | 0.036405 | 0.073742 | 0.033762 | 56.666 | Yes |
| rs2651106 | 19 | 35440959 | G/A | -0.055104 | 0.011513 | 0.068019 | 0.023351 | 0.038334 | 0.021359 | -0.003267 | 0.011315 | -0.023056 | 0.022809 | 0.018201 | 0.020749 | 22.908 | No |
| rs2965157 | 19 | 45176340 | C/T | -0.260131 | 0.029112 | -0.030956 | 0.058931 | -0.012280 | 0.054277 | -0.037691 | 0.028548 | 0.115860 | 0.058178 | -0.028497 | 0.053339 | 79.844 | Yes |
| rs2927437 | 19 | 45241638 | G/A | -0.059587 | 0.012764 | 0.029905 | 0.025359 | -0.041283 | 0.023677 | 0.024233 | 0.012500 | -0.038657 | 0.024814 | -0.004827 | 0.023182 | 21.794 | No |
| rs4803759 | 19 | 45327459 | C/T | 0.098003 | 0.011487 | 0.000575 | 0.023200 | -0.002352 | 0.021168 | 0.010923 | 0.011297 | -0.066171 | 0.022714 | 0.046461 | 0.020674 | 72.789 | Yes |
| rs394353 | 19 | 45367473 | G/A | 0.075982 | 0.010782 | -0.054851 | 0.021626 | -0.017648 | 0.019643 | 0.009456 | 0.010626 | -0.021130 | 0.021130 | -0.000567 | 0.019144 | 49.662 | Yes |
| rs429358 | 19 | 45411941 | C/T | 0.249871 | 0.013850 | 0.043345 | 0.028136 | -0.020927 | 0.026218 | -0.005457 | 0.013578 | -0.015545 | 0.027568 | 0.032727 | 0.025647 | 325.486 | Yes |
| rs7412 | 19 | 45412079 | T/C | -0.594515 | 0.018296 | -0.005659 | 0.037737 | -0.045700 | 0.034978 | -0.000788 | 0.017957 | 0.016120 | 0.036777 | -0.012305 | 0.034151 | 1055.877 | Yes |
| rs2207132 | 20 | 39142516 | A/G | 0.190220 | 0.027171 | -0.131188 | 0.053917 | 0.040206 | 0.051595 | 0.026647 | 0.026657 | -0.010571 | 0.052517 | -0.042933 | 0.050480 | 49.012 | Yes |

**Table S646:** Non-HDL cholesterol → Self-rated health (37 SNPs, 24 at the stricter selection threshold)

| | | | | Exposure | | | | | | Outcome | | | | | | | |
|---|---|---|---|---|---|---|---|---|---|---|---|---|---|---|---|---|---|
| SNP | Chr | Position (bp) | EA/OA | $\hat{\gamma}_o$ | SE | $\hat{\gamma}_f$ | SE | $\hat{\gamma}_m$ | SE | $\hat{\beta}_o$ | SE | $\hat{\beta}_f$ | SE | $\hat{\beta}_m$ | SE | $F$ | Strict |
| rs77054090 | 1 | 30757968 | A/G | -0.124099 | 0.026277 | 0.190887 | 0.052958 | 0.035355 | 0.048820 | 0.036927 | 0.025910 | -0.003656 | 0.052080 | -0.060012 | 0.048036 | 22.304 | No |
| rs11591147 | 1 | 55505647 | T/G | -0.534955 | 0.038307 | 0.091616 | 0.080604 | 0.000843 | 0.076843 | 0.001037 | 0.037822 | 0.002552 | 0.078744 | 0.021218 | 0.074871 | 195.020 | Yes |
| rs12740374 | 1 | 109817590 | T/G | -0.151554 | 0.012005 | -0.045952 | 0.024528 | 0.009833 | 0.023050 | 0.000874 | 0.011841 | 0.056673 | 0.024000 | -0.044534 | 0.022554 | 159.371 | Yes |
| rs557933 | 1 | 234853268 | C/A | 0.062241 | 0.010750 | -0.020164 | 0.021865 | -0.011960 | 0.019857 | 0.005128 | 0.010624 | 0.005790 | 0.021367 | -0.022771 | 0.019329 | 33.522 | Yes |
| rs693 | 2 | 21232195 | A/G | 0.107605 | 0.010096 | -0.001668 | 0.020458 | -0.000595 | 0.019091 | 0.009902 | 0.009922 | 0.013859 | 0.020040 | -0.023797 | 0.018666 | 113.597 | Yes |
| rs1260326 | 2 | 27730940 | C/T | -0.051151 | 0.010288 | -0.025181 | 0.020881 | 0.013902 | 0.019475 | 0.008556 | 0.010133 | 0.013506 | 0.020436 | -0.017833 | 0.018982 | 24.720 | No |
| rs41360247 | 2 | 44073656 | C/T | -0.118726 | 0.020727 | -0.065850 | 0.042640 | 0.031619 | 0.040045 | -0.023050 | 0.020357 | -0.019935 | 0.041940 | 0.064040 | 0.039048 | 32.811 | Yes |
| rs2430386 | 2 | 63178111 | T/C | 0.053393 | 0.010623 | -0.059297 | 0.021467 | -0.003979 | 0.019631 | 0.010594 | 0.010495 | -0.037228 | 0.021079 | 0.008080 | 0.019240 | 25.262 | No |
| rs1020526 | 4 | 66202712 | C/T | 0.051396 | 0.010676 | -0.046239 | 0.021244 | -0.045896 | 0.019444 | -0.013745 | 0.010545 | 0.001794 | 0.020833 | 0.019019 | 0.019024 | 23.176 | No |
| rs12916 | 5 | 74656539 | C/T | 0.086763 | 0.010336 | -0.008921 | 0.020842 | -0.000029 | 0.019493 | 0.005121 | 0.010173 | 0.006230 | 0.020416 | -0.010409 | 0.019074 | 70.463 | Yes |
| rs11134525 | 5 | 156480648 | T/A | 0.082328 | 0.011024 | -0.081562 | 0.022290 | 0.007726 | 0.020399 | 0.007353 | 0.010870 | 0.020686 | 0.021810 | -0.034697 | 0.019911 | 55.772 | Yes |
| rs2040748 | 6 | 31243785 | T/G | 0.073502 | 0.012859 | -0.009288 | 0.026129 | -0.071525 | 0.024088 | 0.012055 | 0.012677 | -0.020943 | 0.025617 | -0.016003 | 0.023595 | 32.673 | Yes |
| rs11753995 | 6 | 160575366 | A/G | 0.073938 | 0.013737 | -0.025252 | 0.027847 | -0.024202 | 0.025657 | 0.005899 | 0.013552 | -0.002010 | 0.027316 | -0.026453 | 0.025082 | 28.970 | No |
| rs74617384 | 6 | 160997118 | T/A | 0.136090 | 0.018381 | 0.015448 | 0.036804 | -0.025823 | 0.034342 | 0.008060 | 0.018093 | 0.019741 | 0.036096 | -0.065023 | 0.033599 | 54.817 | Yes |
| rs983309 | 8 | 9177732 | G/T | 0.071566 | 0.015571 | -0.019011 | 0.031384 | -0.031486 | 0.029483 | -0.035904 | 0.015277 | -0.023697 | 0.030715 | 0.096214 | 0.028818 | 21.124 | No |
| rs2081687 | 8 | 59388565 | C/T | -0.061182 | 0.010721 | 0.050694 | 0.021659 | -0.008044 | 0.020175 | 0.003319 | 0.010544 | -0.002222 | 0.021227 | 0.004330 | 0.019767 | 32.567 | Yes |
| rs6982502 | 8 | 126479362 | T/C | -0.082872 | 0.010056 | 0.052132 | 0.020560 | -0.039720 | 0.019211 | 0.005595 | 0.009888 | -0.017619 | 0.020053 | 0.008584 | 0.018710 | 67.915 | Yes |
| rs2254819 | 9 | 107666414 | C/T | -0.052062 | 0.010073 | 0.063226 | 0.020432 | -0.006976 | 0.018916 | 0.016572 | 0.009907 | -0.016115 | 0.019995 | -0.003145 | 0.018509 | 26.713 | No |
| rs635634 | 9 | 136155000 | T/C | 0.099374 | 0.013039 | -0.022427 | 0.026373 | -0.010540 | 0.024736 | -0.003890 | 0.012817 | -0.006882 | 0.025749 | -0.006751 | 0.024165 | 58.084 | Yes |

**Table S646:** Non-HDL cholesterol $\rightarrow$ Self-rated health (37 SNPs, 24 at the stricter selection threshold) (continued)

| | | | | Exposure | | | | | | Outcome | | | | | | | |
|---|---|---|---|---|---|---|---|---|---|---|---|---|---|---|---|---|---|
| SNP | Chr | Position (bp) | EA/OA | $\hat{\gamma}_o$ | SE | $\hat{\gamma}_f$ | SE | $\hat{\gamma}_m$ | SE | $\hat{\beta}_o$ | SE | $\hat{\beta}_f$ | SE | $\hat{\beta}_m$ | SE | $F$ | Strict |
| rs174535 | 11 | 61551356 | C/T | -0.048767 | 0.010563 | -0.018356 | 0.021287 | 0.031691 | 0.019802 | 0.009505 | 0.010404 | 0.005494 | 0.020848 | -0.014556 | 0.019348 | 21.315 | No |
| rs11604424 | 11 | 116651115 | T/C | -0.083335 | 0.012959 | 0.031092 | 0.026308 | -0.003560 | 0.024222 | -0.003259 | 0.012767 | 0.001736 | 0.025879 | 0.008892 | 0.023740 | 41.353 | Yes |
| rs73632737 | 11 | 126226775 | C/G | 0.092602 | 0.019340 | -0.010246 | 0.037957 | -0.028165 | 0.035560 | -0.008547 | 0.019012 | 0.008405 | 0.037172 | 0.008568 | 0.034779 | 22.926 | No |
| rs11158871 | 14 | 71091142 | T/C | -0.054319 | 0.011401 | 0.032524 | 0.023076 | 0.036829 | 0.020930 | -0.009568 | 0.011253 | 0.011470 | 0.022585 | 0.016191 | 0.020434 | 22.700 | No |
| rs2287997 | 16 | 72140553 | A/G | 0.092781 | 0.013321 | -0.033082 | 0.027182 | -0.013591 | 0.025449 | -0.030645 | 0.013122 | 0.043663 | 0.026562 | 0.007427 | 0.024763 | 48.511 | Yes |
| rs11079784 | 17 | 45702280 | C/T | -0.052492 | 0.010044 | 0.013564 | 0.020380 | 0.023454 | 0.019037 | 0.001346 | 0.009863 | -0.003708 | 0.019894 | 0.008339 | 0.018578 | 27.313 | No |
| rs77542162 | 17 | 67081278 | G/A | 0.188305 | 0.033340 | 0.001264 | 0.065288 | -0.027366 | 0.062250 | -0.007466 | 0.032409 | -0.030023 | 0.063733 | 0.042733 | 0.060823 | 31.900 | Yes |
| rs11668477 | 19 | 11195030 | G/A | -0.152014 | 0.012327 | -0.013635 | 0.024729 | 0.034372 | 0.023169 | 0.001474 | 0.012130 | 0.003462 | 0.024267 | -0.000941 | 0.022722 | 152.073 | Yes |
| rs2738447 | 19 | 11227480 | C/A | 0.063867 | 0.010708 | -0.008607 | 0.021704 | 0.006983 | 0.019826 | 0.003776 | 0.010577 | -0.017260 | 0.021261 | 0.005227 | 0.019388 | 35.574 | Yes |
| rs56255430 | 19 | 19477877 | C/A | -0.138186 | 0.018357 | 0.012213 | 0.037110 | 0.013793 | 0.034439 | -0.012281 | 0.018035 | -0.048576 | 0.036517 | 0.061291 | 0.033883 | 56.666 | Yes |
| rs2651106 | 19 | 35440959 | G/A | -0.055104 | 0.011513 | 0.068019 | 0.023351 | 0.038334 | 0.021359 | 0.013187 | 0.011353 | 0.000969 | 0.022872 | -0.028050 | 0.020827 | 22.908 | No |
| rs2965157 | 19 | 45176340 | C/T | -0.260131 | 0.029112 | -0.030956 | 0.058931 | -0.012280 | 0.054277 | 0.013598 | 0.028714 | -0.092824 | 0.058400 | 0.073619 | 0.053657 | 79.844 | Yes |
| rs2927437 | 19 | 45241638 | G/A | -0.059587 | 0.012764 | 0.029905 | 0.025359 | -0.041283 | 0.023677 | 0.002566 | 0.012564 | 0.013525 | 0.024904 | -0.024716 | 0.023263 | 21.794 | No |
| rs4803759 | 19 | 45327459 | C/T | 0.098003 | 0.011487 | 0.000575 | 0.023200 | -0.002352 | 0.021168 | -0.019708 | 0.011337 | 0.032571 | 0.022759 | -0.006869 | 0.020728 | 72.789 | Yes |
| rs394353 | 19 | 45367473 | G/A | 0.075982 | 0.010782 | -0.054851 | 0.021626 | -0.017648 | 0.019643 | -0.000335 | 0.010653 | 0.009679 | 0.021185 | -0.022591 | 0.019215 | 49.662 | Yes |
| rs429358 | 19 | 45411941 | C/T | 0.249871 | 0.013850 | 0.043345 | 0.028136 | -0.020927 | 0.026218 | 0.026807 | 0.013648 | -0.005413 | 0.027642 | -0.045605 | 0.025723 | 325.486 | Yes |
| rs7412 | 19 | 45412079 | T/C | -0.594515 | 0.018296 | -0.005659 | 0.037737 | -0.045700 | 0.034978 | 0.003163 | 0.018036 | -0.036307 | 0.036877 | 0.030277 | 0.034241 | 1055.877 | Yes |
| rs2207132 | 20 | 39142516 | A/G | 0.190220 | 0.027171 | -0.131188 | 0.053917 | 0.040206 | 0.051595 | -0.019574 | 0.026745 | 0.024085 | 0.052832 | 0.004760 | 0.050805 | 49.012 | Yes |

**Table S647:** Non-HDL cholesterol $\rightarrow$ Subjective well-being (37 SNPs, 24 at the stricter selection threshold)

| | | | | Exposure | | | | | | Outcome | | | | | | | |
|---|---|---|---|---|---|---|---|---|---|---|---|---|---|---|---|---|---|
| SNP | Chr | Position (bp) | EA/OA | $\hat{\gamma}_o$ | SE | $\hat{\gamma}_f$ | SE | $\hat{\gamma}_m$ | SE | $\hat{\beta}_o$ | SE | $\hat{\beta}_f$ | SE | $\hat{\beta}_m$ | SE | $F$ | Strict |
| rs77054090 | 1 | 30757968 | A/G | -0.124099 | 0.026277 | 0.190887 | 0.052958 | 0.035355 | 0.048820 | -0.055615 | 0.040526 | 0.045620 | 0.081030 | 0.079432 | 0.077330 | 22.304 | No |
| rs11591147 | 1 | 55505647 | T/G | -0.534955 | 0.038307 | 0.091616 | 0.080604 | 0.000843 | 0.076843 | -0.031148 | 0.059763 | 0.138810 | 0.120062 | -0.063109 | 0.115776 | 195.020 | Yes |
| rs12740374 | 1 | 109817590 | T/G | -0.151554 | 0.012005 | -0.045952 | 0.024528 | 0.009833 | 0.023050 | -0.023818 | 0.019180 | -0.013020 | 0.038222 | 0.056767 | 0.036304 | 159.371 | Yes |
| rs557933 | 1 | 234853268 | C/A | 0.062241 | 0.010750 | -0.020164 | 0.021865 | -0.011960 | 0.019857 | -0.024081 | 0.017171 | 0.047164 | 0.034398 | -0.003325 | 0.031129 | 33.522 | Yes |
| rs693 | 2 | 21232195 | A/G | 0.107605 | 0.010096 | -0.001668 | 0.020458 | -0.000595 | 0.019091 | -0.012723 | 0.016030 | 0.040946 | 0.031923 | -0.013746 | 0.029962 | 113.597 | Yes |
| rs1260326 | 2 | 27730940 | C/T | -0.051151 | 0.010288 | -0.025181 | 0.020881 | 0.013902 | 0.019475 | 0.014654 | 0.016255 | 0.010198 | 0.032369 | -0.019124 | 0.030411 | 24.720 | No |
| rs41360247 | 2 | 44073656 | C/T | -0.118726 | 0.020727 | -0.065850 | 0.042640 | 0.031619 | 0.040045 | -0.025778 | 0.032397 | 0.036084 | 0.066373 | 0.027670 | 0.062978 | 32.811 | Yes |
| rs2430386 | 2 | 63178111 | T/C | 0.053393 | 0.010623 | -0.059297 | 0.021467 | -0.003979 | 0.019631 | 0.026876 | 0.016857 | -0.026755 | 0.033366 | -0.024766 | 0.030775 | 25.262 | No |
| rs1020526 | 4 | 66202712 | C/T | 0.051396 | 0.010676 | -0.046239 | 0.021244 | -0.045896 | 0.019444 | -0.001822 | 0.016915 | -0.015652 | 0.032792 | 0.018324 | 0.030222 | 23.176 | No |
| rs12916 | 5 | 74656539 | C/T | 0.086763 | 0.010336 | -0.008921 | 0.020842 | -0.000029 | 0.019493 | -0.031355 | 0.016379 | -0.004274 | 0.032004 | 0.047147 | 0.030518 | 70.463 | Yes |
| rs11134525 | 5 | 156480648 | T/A | 0.082328 | 0.011024 | -0.081562 | 0.022290 | 0.007726 | 0.020399 | 0.008269 | 0.017725 | 0.022718 | 0.034836 | -0.040229 | 0.032016 | 55.772 | Yes |
| rs2040748 | 6 | 31243785 | T/G | 0.073502 | 0.012859 | -0.009288 | 0.026129 | -0.071525 | 0.024088 | -0.030399 | 0.020701 | 0.044886 | 0.040145 | -0.015702 | 0.037192 | 32.673 | Yes |
| rs11753995 | 6 | 160575366 | A/G | 0.073938 | 0.013737 | -0.025252 | 0.027847 | -0.024202 | 0.025657 | 0.023804 | 0.021763 | 0.006889 | 0.043028 | -0.049320 | 0.039816 | 28.970 | No |
| rs74617384 | 6 | 160997118 | T/A | 0.136090 | 0.018381 | 0.015448 | 0.036804 | -0.025823 | 0.034342 | -0.046762 | 0.028909 | 0.032916 | 0.056698 | 0.069246 | 0.053920 | 54.817 | Yes |
| rs983309 | 8 | 9177732 | G/T | 0.071566 | 0.015571 | -0.019011 | 0.031384 | -0.031486 | 0.029483 | -0.025721 | 0.024239 | 0.021742 | 0.049809 | 0.014399 | 0.046925 | 21.124 | No |
| rs2081687 | 8 | 59388565 | C/T | -0.061182 | 0.010721 | 0.050694 | 0.021659 | -0.008044 | 0.020175 | -0.003161 | 0.016880 | -0.060079 | 0.033687 | 0.065917 | 0.031890 | 32.567 | Yes |
| rs6982502 | 8 | 126479362 | T/C | -0.082872 | 0.010056 | 0.052132 | 0.020560 | -0.039720 | 0.019211 | -0.006381 | 0.015989 | -0.009408 | 0.032348 | 0.019740 | 0.030226 | 67.915 | Yes |
| rs2254819 | 9 | 107666414 | C/T | -0.052062 | 0.010073 | 0.063226 | 0.020432 | -0.006976 | 0.018916 | 0.011323 | 0.015881 | 0.014231 | 0.031528 | -0.036820 | 0.029263 | 26.713 | No |
| rs635634 | 9 | 136155000 | T/C | 0.099374 | 0.013039 | -0.022427 | 0.026373 | -0.010540 | 0.024736 | -0.011988 | 0.020392 | -0.011439 | 0.040873 | 0.037284 | 0.039146 | 58.084 | Yes |

**Table S647:** Non-HDL cholesterol $\rightarrow$ Subjective well-being (37 SNPs, 24 at the stricter selection threshold) (continued)

| | | | | Exposure | | | | | | Outcome | | | | | | | |
|---|---|---|---|---|---|---|---|---|---|---|---|---|---|---|---|---|---|
| SNP | Chr | Position (bp) | EA/OA | $\hat{\gamma}_o$ | SE | $\hat{\gamma}_f$ | SE | $\hat{\gamma}_m$ | SE | $\hat{\beta}_o$ | SE | $\hat{\beta}_f$ | SE | $\hat{\beta}_m$ | SE | $F$ | Strict |
| rs174535 | 11 | 61551356 | C/T | -0.048767 | 0.010563 | -0.018356 | 0.021287 | 0.031691 | 0.019802 | -0.015860 | 0.016615 | -0.010933 | 0.032850 | 0.036707 | 0.030785 | 21.315 | No |
| rs11604424 | 11 | 116651115 | T/C | -0.083335 | 0.012959 | 0.031092 | 0.026308 | -0.003560 | 0.024222 | 0.001948 | 0.020717 | 0.007636 | 0.041032 | -0.014576 | 0.037579 | 41.353 | Yes |
| rs73632737 | 11 | 126226775 | C/G | 0.092602 | 0.019340 | -0.010246 | 0.037957 | -0.028165 | 0.035560 | -0.017582 | 0.030829 | -0.050707 | 0.058984 | 0.049675 | 0.056912 | 22.926 | No |
| rs11158871 | 14 | 71091142 | T/C | -0.054319 | 0.011401 | 0.032524 | 0.023076 | 0.036829 | 0.020930 | -0.021342 | 0.018132 | -0.010341 | 0.035613 | 0.055067 | 0.032582 | 22.700 | No |
| rs2287997 | 16 | 72140553 | A/G | 0.092781 | 0.013321 | -0.033082 | 0.027182 | -0.013591 | 0.025449 | -0.013955 | 0.021003 | 0.037392 | 0.041646 | -0.010639 | 0.039487 | 48.511 | Yes |
| rs11079784 | 17 | 45702280 | C/T | -0.052492 | 0.010044 | 0.013564 | 0.020380 | 0.023454 | 0.019037 | 0.015099 | 0.015870 | -0.016625 | 0.031374 | 0.002468 | 0.029347 | 27.313 | No |
| rs77542162 | 17 | 67081278 | G/A | 0.188305 | 0.033340 | 0.001264 | 0.065288 | -0.027366 | 0.062250 | -0.014329 | 0.052418 | -0.233698 | 0.103673 | 0.284912 | 0.100348 | 31.900 | Yes |
| rs11668477 | 19 | 11195030 | G/A | -0.152014 | 0.012327 | -0.013635 | 0.024729 | 0.034372 | 0.023169 | 0.003952 | 0.019545 | -0.040205 | 0.038510 | 0.027294 | 0.036372 | 152.073 | Yes |
| rs2738447 | 19 | 11227480 | C/A | 0.063867 | 0.010708 | -0.008607 | 0.021704 | 0.006983 | 0.019826 | 0.008748 | 0.017094 | -0.015375 | 0.034153 | 0.010974 | 0.031337 | 35.574 | Yes |
| rs56255430 | 19 | 19477877 | C/A | -0.138186 | 0.018357 | 0.012213 | 0.037110 | 0.013793 | 0.034439 | -0.067085 | 0.029179 | 0.058345 | 0.056762 | 0.092212 | 0.053182 | 56.666 | Yes |
| rs2651106 | 19 | 35440959 | G/A | -0.055104 | 0.011513 | 0.068019 | 0.023351 | 0.038334 | 0.021359 | -0.012669 | 0.018386 | 0.032691 | 0.037142 | -0.014597 | 0.034190 | 22.908 | No |
| rs2965157 | 19 | 45176340 | C/T | -0.260131 | 0.029112 | -0.030956 | 0.058931 | -0.012280 | 0.054277 | -0.045592 | 0.046534 | 0.112490 | 0.095182 | -0.052585 | 0.084850 | 79.844 | Yes |
| rs2927437 | 19 | 45241638 | G/A | -0.059587 | 0.012764 | 0.029905 | 0.025359 | -0.041283 | 0.023677 | 0.044086 | 0.020247 | -0.044265 | 0.039322 | -0.044320 | 0.036591 | 21.794 | No |
| rs4803759 | 19 | 45327459 | C/T | 0.098003 | 0.011487 | 0.000575 | 0.023200 | -0.002352 | 0.021168 | -0.016735 | 0.018312 | 0.003176 | 0.036259 | 0.036219 | 0.033195 | 72.789 | Yes |
| rs394353 | 19 | 45367473 | G/A | 0.075982 | 0.010782 | -0.054851 | 0.021626 | -0.017648 | 0.019643 | -0.010125 | 0.017286 | 0.000988 | 0.033475 | -0.001597 | 0.030630 | 49.662 | Yes |
| rs429358 | 19 | 45411941 | C/T | 0.249871 | 0.013850 | 0.043345 | 0.028136 | -0.020927 | 0.026218 | 0.006536 | 0.021856 | -0.005386 | 0.043625 | 0.000440 | 0.041025 | 325.486 | Yes |
| rs7412 | 19 | 45412079 | T/C | -0.594515 | 0.018296 | -0.005659 | 0.037737 | -0.045700 | 0.034978 | -0.032035 | 0.029611 | 0.080980 | 0.059357 | -0.046375 | 0.056336 | 1055.877 | Yes |
| rs2207132 | 20 | 39142516 | A/G | 0.190220 | 0.027171 | -0.131188 | 0.053917 | 0.040206 | 0.051595 | 0.031179 | 0.042310 | -0.131679 | 0.082138 | 0.120109 | 0.079087 | 49.012 | Yes |

**Table S648:** Non-HDL cholesterol $\rightarrow$ Systolic blood pressure (37 SNPs, 24 at the stricter selection threshold)

| | | | | Exposure | | | | | | Outcome | | | | | | | |
|---|---|---|---|---|---|---|---|---|---|---|---|---|---|---|---|---|---|
| SNP | Chr | Position (bp) | EA/OA | $\hat{\gamma}_o$ | SE | $\hat{\gamma}_f$ | SE | $\hat{\gamma}_m$ | SE | $\hat{\beta}_o$ | SE | $\hat{\beta}_f$ | SE | $\hat{\beta}_m$ | SE | $F$ | Strict |
| rs77054090 | 1 | 30757968 | A/G | -0.124099 | 0.026277 | 0.190887 | 0.052958 | 0.035355 | 0.048820 | -0.009996 | 0.025864 | 0.011958 | 0.052301 | 0.003561 | 0.048300 | 22.304 | No |
| rs11591147 | 1 | 55505647 | T/G | -0.534955 | 0.038307 | 0.091616 | 0.080604 | 0.000843 | 0.076843 | 0.041958 | 0.037668 | 0.010261 | 0.079673 | -0.096857 | 0.075950 | 195.020 | Yes |
| rs12740374 | 1 | 109817590 | T/G | -0.151554 | 0.012005 | -0.045952 | 0.024528 | 0.009833 | 0.023050 | 0.016354 | 0.011820 | -0.021376 | 0.024163 | -0.016665 | 0.022720 | 159.371 | Yes |
| rs557933 | 1 | 234853268 | C/A | 0.062241 | 0.010750 | -0.020164 | 0.021865 | -0.011960 | 0.019857 | 0.003510 | 0.010580 | 0.007863 | 0.021481 | -0.015540 | 0.019469 | 33.522 | Yes |
| rs693 | 2 | 21232195 | A/G | 0.107605 | 0.010096 | -0.001668 | 0.020458 | -0.000595 | 0.019091 | 0.018776 | 0.009915 | -0.027652 | 0.020151 | -0.005967 | 0.018780 | 113.597 | Yes |
| rs1260326 | 2 | 27730940 | C/T | -0.051151 | 0.010288 | -0.025181 | 0.020881 | 0.013902 | 0.019475 | -0.000877 | 0.010126 | -0.012586 | 0.020522 | 0.002895 | 0.019091 | 24.720 | No |
| rs41360247 | 2 | 44073656 | C/T | -0.118726 | 0.020727 | -0.065850 | 0.042640 | 0.031619 | 0.040045 | -0.006984 | 0.020326 | -0.046729 | 0.042077 | 0.050890 | 0.039140 | 32.811 | Yes |
| rs2430386 | 2 | 63178111 | T/C | 0.053393 | 0.010623 | -0.059297 | 0.021467 | -0.003979 | 0.019631 | 0.001987 | 0.010449 | -0.004387 | 0.021177 | -0.003721 | 0.019359 | 25.262 | No |
| rs1020526 | 4 | 66202712 | C/T | 0.051396 | 0.010676 | -0.046239 | 0.021244 | -0.045896 | 0.019444 | 0.005249 | 0.010519 | -0.006022 | 0.020906 | -0.006041 | 0.019119 | 23.176 | No |
| rs12916 | 5 | 74656539 | C/T | 0.086763 | 0.010336 | -0.008921 | 0.020842 | -0.000029 | 0.019493 | -0.001552 | 0.010165 | 0.002242 | 0.020539 | 0.001660 | 0.019183 | 70.463 | Yes |
| rs11134525 | 5 | 156480648 | T/A | 0.082328 | 0.011024 | -0.081562 | 0.022290 | 0.007726 | 0.020399 | 0.014023 | 0.010843 | -0.029469 | 0.021915 | 0.003066 | 0.020038 | 55.772 | Yes |
| rs2040748 | 6 | 31243785 | T/G | 0.073502 | 0.012859 | -0.009288 | 0.026129 | -0.071525 | 0.024088 | 0.013287 | 0.012672 | -0.008135 | 0.025756 | -0.026807 | 0.023731 | 32.673 | Yes |
| rs11753995 | 6 | 160575366 | A/G | 0.073938 | 0.013737 | -0.025252 | 0.027847 | -0.024202 | 0.025657 | 0.006231 | 0.013492 | -0.027816 | 0.027410 | 0.023222 | 0.025202 | 28.970 | No |
| rs74617384 | 6 | 160997118 | T/A | 0.136090 | 0.018381 | 0.015448 | 0.036804 | -0.025823 | 0.034342 | -0.011995 | 0.018103 | 0.008495 | 0.036253 | 0.023291 | 0.033784 | 54.817 | Yes |
| rs983309 | 8 | 9177732 | G/T | 0.071566 | 0.015571 | -0.019011 | 0.031384 | -0.031486 | 0.029483 | 0.027194 | 0.015258 | -0.086800 | 0.030855 | 0.017884 | 0.028987 | 21.124 | No |
| rs2081687 | 8 | 59388565 | C/T | -0.061182 | 0.010721 | 0.050694 | 0.021659 | -0.008044 | 0.020175 | -0.003379 | 0.010529 | 0.001214 | 0.021341 | 0.003889 | 0.019898 | 32.567 | Yes |
| rs6982502 | 8 | 126479362 | T/C | -0.082872 | 0.010056 | 0.052132 | 0.020560 | -0.039720 | 0.019211 | 0.014083 | 0.009878 | -0.025430 | 0.020174 | -0.017809 | 0.018830 | 67.915 | Yes |
| rs2254819 | 9 | 107666414 | C/T | -0.052062 | 0.010073 | 0.063226 | 0.020432 | -0.006976 | 0.018916 | -0.003878 | 0.009901 | -0.010626 | 0.020079 | 0.019094 | 0.018604 | 26.713 | No |
| rs635634 | 9 | 136155000 | T/C | 0.099374 | 0.013039 | -0.022427 | 0.026373 | -0.010540 | 0.024736 | 0.001508 | 0.012816 | -0.004952 | 0.025967 | -0.008877 | 0.024359 | 58.084 | Yes |

**Table S648:** Non-HDL cholesterol → Systolic blood pressure (37 SNPs, 24 at the stricter selection threshold) (continued)

| | | | | Exposure | | | | | | Outcome | | | | | | | |
|---|---|---|---|---|---|---|---|---|---|---|---|---|---|---|---|---|---|
| SNP | Chr | Position (bp) | EA/OA | $\hat{\gamma}_o$ | SE | $\hat{\gamma}_f$ | SE | $\hat{\gamma}_m$ | SE | $\hat{\beta}_o$ | SE | $\hat{\beta}_f$ | SE | $\hat{\beta}_m$ | SE | $F$ | Strict |
| rs174535 | 11 | 61551356 | C/T | -0.048767 | 0.010563 | -0.018356 | 0.021287 | 0.031691 | 0.019802 | 0.002921 | 0.010393 | -0.008392 | 0.020970 | -0.000781 | 0.019488 | 21.315 | No |
| rs11604424 | 11 | 116651115 | T/C | -0.083335 | 0.012959 | 0.031092 | 0.026308 | -0.003560 | 0.024222 | 0.000875 | 0.012742 | -0.010632 | 0.026003 | 0.001936 | 0.023902 | 41.353 | Yes |
| rs73632737 | 11 | 126226775 | C/G | 0.092602 | 0.019340 | -0.010246 | 0.037957 | -0.028165 | 0.035560 | 0.053154 | 0.018995 | -0.037706 | 0.037419 | -0.047337 | 0.034973 | 22.926 | No |
| rs11158871 | 14 | 71091142 | T/C | -0.054319 | 0.011401 | 0.032524 | 0.023076 | 0.036829 | 0.020930 | 0.007287 | 0.011214 | -0.012903 | 0.022699 | -0.000034 | 0.020593 | 22.700 | No |
| rs2287997 | 16 | 72140553 | A/G | 0.092781 | 0.013321 | -0.033082 | 0.027182 | -0.013591 | 0.025449 | -0.007604 | 0.013088 | -0.015985 | 0.026661 | 0.027339 | 0.024898 | 48.511 | Yes |
| rs11079784 | 17 | 45702280 | C/T | -0.052492 | 0.010044 | 0.013564 | 0.020380 | 0.023454 | 0.019037 | -0.006155 | 0.009854 | 0.009649 | 0.020000 | -0.001810 | 0.018687 | 27.313 | No |
| rs77542162 | 17 | 67081278 | G/A | 0.188305 | 0.033340 | 0.001264 | 0.065288 | -0.027366 | 0.062250 | -0.014773 | 0.032344 | -0.013274 | 0.064036 | -0.007438 | 0.061200 | 31.900 | Yes |
| rs11668477 | 19 | 11195030 | G/A | -0.152014 | 0.012327 | -0.013635 | 0.024729 | 0.034372 | 0.023169 | -0.005297 | 0.012118 | 0.022866 | 0.024413 | -0.009578 | 0.022892 | 152.073 | Yes |
| rs2738447 | 19 | 11227480 | C/A | 0.063867 | 0.010708 | -0.008607 | 0.021704 | 0.006983 | 0.019826 | -0.003053 | 0.010542 | 0.008430 | 0.021357 | 0.005133 | 0.019498 | 35.574 | Yes |
| rs56255430 | 19 | 19477877 | C/A | -0.138186 | 0.018357 | 0.012213 | 0.037110 | 0.013793 | 0.034439 | 0.011572 | 0.018037 | -0.003905 | 0.036740 | 0.003474 | 0.034075 | 56.666 | Yes |
| rs2651106 | 19 | 35440959 | G/A | -0.055104 | 0.011513 | 0.068019 | 0.023351 | 0.038334 | 0.021359 | -0.025174 | 0.011320 | 0.041495 | 0.022955 | 0.007181 | 0.020945 | 22.908 | No |
| rs2965157 | 19 | 45176340 | C/T | -0.260131 | 0.029112 | -0.030956 | 0.058931 | -0.012280 | 0.054277 | -0.036145 | 0.028621 | 0.008912 | 0.058532 | 0.055817 | 0.053660 | 79.844 | Yes |
| rs2927437 | 19 | 45241638 | G/A | -0.059587 | 0.012764 | 0.029905 | 0.025359 | -0.041283 | 0.023677 | -0.005850 | 0.012557 | 0.021169 | 0.025041 | -0.010453 | 0.023404 | 21.794 | No |
| rs4803759 | 19 | 45327459 | C/T | 0.098003 | 0.011487 | 0.000575 | 0.023200 | -0.002352 | 0.021168 | 0.013114 | 0.011296 | -0.019173 | 0.022885 | 0.009026 | 0.020858 | 72.789 | Yes |
| rs394353 | 19 | 45367473 | G/A | 0.075982 | 0.010782 | -0.054851 | 0.021626 | -0.017648 | 0.019643 | 0.008712 | 0.010610 | -0.008005 | 0.021271 | -0.011351 | 0.019309 | 49.662 | Yes |
| rs429358 | 19 | 45411941 | C/T | 0.249871 | 0.013850 | 0.043345 | 0.028136 | -0.020927 | 0.026218 | 0.026674 | 0.013658 | -0.025957 | 0.027781 | -0.009336 | 0.025895 | 325.486 | Yes |
| rs7412 | 19 | 45412079 | T/C | -0.594515 | 0.018296 | -0.005659 | 0.037737 | -0.045700 | 0.034978 | -0.059082 | 0.017998 | 0.044997 | 0.037073 | 0.022942 | 0.034477 | 1055.877 | Yes |
| rs2207132 | 20 | 39142516 | A/G | 0.190220 | 0.027171 | -0.131188 | 0.053917 | 0.040206 | 0.051595 | -0.003048 | 0.026704 | -0.032680 | 0.052932 | 0.049063 | 0.050840 | 49.012 | Yes |

### Number of children

**Table S649:** Number of children → Age at first birth (4 SNPs, 0 at the stricter selection threshold)

| | | | | Exposure | | | | | | Outcome | | | | | | | |
|---|---|---|---|---|---|---|---|---|---|---|---|---|---|---|---|---|---|
| SNP | Chr | Position (bp) | EA/OA | $\hat{\gamma}_o$ | SE | $\hat{\gamma}_f$ | SE | $\hat{\gamma}_m$ | SE | $\hat{\beta}_o$ | SE | $\hat{\beta}_f$ | SE | $\hat{\beta}_m$ | SE | $F$ | Strict |
| rs9833557 | 3 | 98221226 | C/A | -0.109478 | 0.021926 | 0.075751 | 0.044239 | 0.138107 | 0.041356 | 0.003603 | 0.032857 | 0.066795 | 0.070077 | -0.079121 | 0.064737 | 24.931 | No |
| rs4912610 | 5 | 141054240 | C/T | 0.066625 | 0.013631 | -0.081097 | 0.027509 | -0.046975 | 0.025622 | -0.022431 | 0.021163 | -0.019752 | 0.043937 | 0.032193 | 0.041069 | 23.890 | No |
| rs34688464 | 10 | 91802826 | G/A | -0.097928 | 0.020896 | 0.104927 | 0.041683 | 0.090259 | 0.038412 | 0.058397 | 0.031353 | -0.066455 | 0.064329 | -0.106769 | 0.058943 | 21.963 | No |
| rs1556059 | 13 | 36743924 | T/C | 0.054026 | 0.011816 | -0.066046 | 0.023873 | -0.041899 | 0.022013 | -0.006251 | 0.018497 | -0.051082 | 0.038284 | 0.051567 | 0.035349 | 20.906 | No |

**Table S650:** Number of children → Age at menarche (4 SNPs, 0 at the stricter selection threshold)

| | | | | Exposure | | | | | | Outcome | | | | | | | |
|---|---|---|---|---|---|---|---|---|---|---|---|---|---|---|---|---|---|
| SNP | Chr | Position (bp) | EA/OA | $\hat{\gamma}_o$ | SE | $\hat{\gamma}_f$ | SE | $\hat{\gamma}_m$ | SE | $\hat{\beta}_o$ | SE | $\hat{\beta}_f$ | SE | $\hat{\beta}_m$ | SE | $F$ | Strict |
| rs9833557 | 3 | 98221226 | C/A | -0.109478 | 0.021926 | 0.075751 | 0.044239 | 0.138107 | 0.041356 | -0.021136 | 0.028708 | 0.042175 | 0.058312 | 0.000079 | 0.054352 | 24.931 | No |
| rs4912610 | 5 | 141054240 | C/T | 0.066625 | 0.013631 | -0.081097 | 0.027509 | -0.046975 | 0.025622 | -0.027561 | 0.018004 | 0.036857 | 0.035924 | 0.012662 | 0.033240 | 23.890 | No |
| rs34688464 | 10 | 91802826 | G/A | -0.097928 | 0.020896 | 0.104927 | 0.041683 | 0.090259 | 0.038412 | 0.006202 | 0.027651 | -0.051605 | 0.054066 | 0.026917 | 0.049099 | 21.963 | No |
| rs1556059 | 13 | 36743924 | T/C | 0.054026 | 0.011816 | -0.066046 | 0.023873 | -0.041899 | 0.022013 | -0.016621 | 0.015680 | -0.021802 | 0.031502 | 0.060500 | 0.028750 | 20.906 | No |

**Table S651:** Number of children → Asthma (4 SNPs, 0 at the stricter selection threshold)

| | | | | Exposure | | | | | | Outcome | | | | | | | |
|---|---|---|---|---|---|---|---|---|---|---|---|---|---|---|---|---|---|
| SNP | Chr | Position (bp) | EA/OA | $\hat{\gamma}_o$ | SE | $\hat{\gamma}_f$ | SE | $\hat{\gamma}_m$ | SE | $\hat{\beta}_o$ | SE | $\hat{\beta}_f$ | SE | $\hat{\beta}_m$ | SE | $F$ | Strict |
| rs9833557 | 3 | 98221226 | C/A | -0.109478 | 0.021926 | 0.075751 | 0.044239 | 0.138107 | 0.041356 | 0.006662 | 0.008198 | 0.005801 | 0.016481 | -0.022460 | 0.015420 | 24.931 | No |
| rs4912610 | 5 | 141054240 | C/T | 0.066625 | 0.013631 | -0.081097 | 0.027509 | -0.046975 | 0.025622 | -0.001387 | 0.005101 | 0.004870 | 0.010278 | -0.003758 | 0.009556 | 23.890 | No |
| rs34688464 | 10 | 91802826 | G/A | -0.097928 | 0.020896 | 0.104927 | 0.041683 | 0.090259 | 0.038412 | 0.006056 | 0.007822 | -0.020361 | 0.015511 | 0.002528 | 0.014325 | 21.963 | No |
| rs1556059 | 13 | 36743924 | T/C | 0.054026 | 0.011816 | -0.066046 | 0.023873 | -0.041899 | 0.022013 | 0.001817 | 0.004424 | 0.005599 | 0.008911 | -0.010484 | 0.008213 | 20.906 | No |

**Table S652:** Number of children → BMI (4 SNPs, 0 at the stricter selection threshold)

| | | | | Exposure | | | | | | Outcome | | | | | | | |
|---|---|---|---|---|---|---|---|---|---|---|---|---|---|---|---|---|---|
| SNP | Chr | Position (bp) | EA/OA | $\hat{\gamma}_o$ | SE | $\hat{\gamma}_f$ | SE | $\hat{\gamma}_m$ | SE | $\hat{\beta}_o$ | SE | $\hat{\beta}_f$ | SE | $\hat{\beta}_m$ | SE | $F$ | Strict |
| rs9833557 | 3 | 98221226 | C/A | -0.109478 | 0.021926 | 0.075751 | 0.044239 | 0.138107 | 0.041356 | -0.019087 | 0.021258 | 0.032009 | 0.043149 | -0.002354 | 0.040407 | 24.931 | No |
| rs4912610 | 5 | 141054240 | C/T | 0.066625 | 0.013631 | -0.081097 | 0.027509 | -0.046975 | 0.025622 | 0.002523 | 0.013248 | 0.005415 | 0.026861 | -0.003928 | 0.025033 | 23.890 | No |
| rs34688464 | 10 | 91802826 | G/A | -0.097928 | 0.020896 | 0.104927 | 0.041683 | 0.090259 | 0.038412 | 0.006586 | 0.020293 | -0.008639 | 0.040627 | -0.013480 | 0.037499 | 21.963 | No |
| rs1556059 | 13 | 36743924 | T/C | 0.054026 | 0.011816 | -0.066046 | 0.023873 | -0.041899 | 0.022013 | 0.004951 | 0.011412 | 0.032034 | 0.023251 | -0.043320 | 0.021509 | 20.906 | No |

**Table S653:** Number of children $\rightarrow$ Cigarettes per day (4 SNPs, 0 at the stricter selection threshold)

| | | | | Exposure | | | | | | Outcome | | | | | | | |
|---|---|---|---|---|---|---|---|---|---|---|---|---|---|---|---|---|---|
| SNP | Chr | Position (bp) | EA/OA | $\hat{\gamma}_o$ | SE | $\hat{\gamma}_f$ | SE | $\hat{\gamma}_m$ | SE | $\hat{\beta}_o$ | SE | $\hat{\beta}_f$ | SE | $\hat{\beta}_m$ | SE | $F$ | Strict |
| rs9833557 | 3 | 98221226 | C/A | -0.109478 | 0.021926 | 0.075751 | 0.044239 | 0.138107 | 0.041356 | -0.018016 | 0.039178 | -0.042489 | 0.084255 | 0.083831 | 0.077579 | 24.931 | No |
| rs4912610 | 5 | 141054240 | C/T | 0.066625 | 0.013631 | -0.081097 | 0.027509 | -0.046975 | 0.025622 | -0.036834 | 0.024885 | -0.006250 | 0.052059 | 0.089451 | 0.047703 | 23.890 | No |
| rs34688464 | 10 | 91802826 | G/A | -0.097928 | 0.020896 | 0.104927 | 0.041683 | 0.090259 | 0.038412 | 0.038402 | 0.037950 | 0.015513 | 0.078244 | -0.093771 | 0.072151 | 21.963 | No |
| rs1556059 | 13 | 36743924 | T/C | 0.054026 | 0.011816 | -0.066046 | 0.023873 | -0.041899 | 0.022013 | -0.055088 | 0.021252 | 0.037249 | 0.045618 | 0.046725 | 0.041837 | 20.906 | No |

**Table S654:** Number of children $\rightarrow$ Cognitive performance (4 SNPs, 0 at the stricter selection threshold)

| | | | | Exposure | | | | | | Outcome | | | | | | | |
|---|---|---|---|---|---|---|---|---|---|---|---|---|---|---|---|---|---|
| SNP | Chr | Position (bp) | EA/OA | $\hat{\gamma}_o$ | SE | $\hat{\gamma}_f$ | SE | $\hat{\gamma}_m$ | SE | $\hat{\beta}_o$ | SE | $\hat{\beta}_f$ | SE | $\hat{\beta}_m$ | SE | $F$ | Strict |
| rs9833557 | 3 | 98221226 | C/A | -0.109478 | 0.021926 | 0.075751 | 0.044239 | 0.138107 | 0.041356 | 0.013921 | 0.033665 | -0.070859 | 0.067879 | 0.032597 | 0.062754 | 24.931 | No |
| rs4912610 | 5 | 141054240 | C/T | 0.066625 | 0.013631 | -0.081097 | 0.027509 | -0.046975 | 0.025622 | 0.030451 | 0.021529 | -0.013531 | 0.042791 | -0.032591 | 0.039924 | 23.890 | No |
| rs34688464 | 10 | 91802826 | G/A | -0.097928 | 0.020896 | 0.104927 | 0.041683 | 0.090259 | 0.038412 | 0.015904 | 0.033187 | -0.004032 | 0.064491 | -0.012488 | 0.059595 | 21.963 | No |
| rs1556059 | 13 | 36743924 | T/C | 0.054026 | 0.011816 | -0.066046 | 0.023873 | -0.041899 | 0.022013 | -0.013221 | 0.018416 | 0.013432 | 0.036826 | -0.006608 | 0.033784 | 20.906 | No |

**Table S655:** Number of children $\rightarrow$ Depressive symptoms (4 SNPs, 0 at the stricter selection threshold)

| | | | | Exposure | | | | | | Outcome | | | | | | | |
|---|---|---|---|---|---|---|---|---|---|---|---|---|---|---|---|---|---|
| SNP | Chr | Position (bp) | EA/OA | $\hat{\gamma}_o$ | SE | $\hat{\gamma}_f$ | SE | $\hat{\gamma}_m$ | SE | $\hat{\beta}_o$ | SE | $\hat{\beta}_f$ | SE | $\hat{\beta}_m$ | SE | $F$ | Strict |
| rs9833557 | 3 | 98221226 | C/A | -0.109478 | 0.021926 | 0.075751 | 0.044239 | 0.138107 | 0.041356 | -0.000445 | 0.022869 | -0.114010 | 0.046069 | 0.110904 | 0.043117 | 24.931 | No |
| rs4912610 | 5 | 141054240 | C/T | 0.066625 | 0.013631 | -0.081097 | 0.027509 | -0.046975 | 0.025622 | -0.002778 | 0.014197 | 0.014986 | 0.028678 | -0.007161 | 0.026611 | 23.890 | No |
| rs34688464 | 10 | 91802826 | G/A | -0.097928 | 0.020896 | 0.104927 | 0.041683 | 0.090259 | 0.038412 | -0.040732 | 0.021696 | 0.070449 | 0.042995 | 0.018549 | 0.039731 | 21.963 | No |
| rs1556059 | 13 | 36743924 | T/C | 0.054026 | 0.011816 | -0.066046 | 0.023873 | -0.041899 | 0.022013 | 0.005258 | 0.012307 | 0.016834 | 0.024737 | -0.027005 | 0.022800 | 20.906 | No |

**Table S656:** Number of children $\rightarrow$ Diastolic blood pressure (4 SNPs, 0 at the stricter selection threshold)

| | | | | Exposure | | | | | | Outcome | | | | | | | |
|---|---|---|---|---|---|---|---|---|---|---|---|---|---|---|---|---|---|
| SNP | Chr | Position (bp) | EA/OA | $\hat{\gamma}_o$ | SE | $\hat{\gamma}_f$ | SE | $\hat{\gamma}_m$ | SE | $\hat{\beta}_o$ | SE | $\hat{\beta}_f$ | SE | $\hat{\beta}_m$ | SE | $F$ | Strict |
| rs9833557 | 3 | 98221226 | C/A | -0.109478 | 0.021926 | 0.075751 | 0.044239 | 0.138107 | 0.041356 | -0.014993 | 0.021952 | 0.057593 | 0.044620 | -0.023410 | 0.041800 | 24.931 | No |
| rs4912610 | 5 | 141054240 | C/T | 0.066625 | 0.013631 | -0.081097 | 0.027509 | -0.046975 | 0.025622 | 0.008509 | 0.013691 | -0.012931 | 0.027875 | -0.007491 | 0.025961 | 23.890 | No |
| rs34688464 | 10 | 91802826 | G/A | -0.097928 | 0.020896 | 0.104927 | 0.041683 | 0.090259 | 0.038412 | 0.001703 | 0.020966 | 0.005086 | 0.042069 | -0.025835 | 0.038899 | 21.963 | No |
| rs1556059 | 13 | 36743924 | T/C | 0.054026 | 0.011816 | -0.066046 | 0.023873 | -0.041899 | 0.022013 | -0.007071 | 0.011809 | 0.041908 | 0.024098 | -0.032474 | 0.022261 | 20.906 | No |

**Table S657:** Number of children → Drinks per week (4 SNPs, 0 at the stricter selection threshold)

| | | | | Exposure | | | | | | Outcome | | | | | | | |
|---|---|---|---|---|---|---|---|---|---|---|---|---|---|---|---|---|---|
| SNP | Chr | Position (bp) | EA/OA | $\hat{\gamma}_o$ | SE | $\hat{\gamma}_f$ | SE | $\hat{\gamma}_m$ | SE | $\hat{\beta}_o$ | SE | $\hat{\beta}_f$ | SE | $\hat{\beta}_m$ | SE | $F$ | Strict |
| rs9833557 | 3 | 98221226 | C/A | -0.109478 | 0.021926 | 0.075751 | 0.044239 | 0.138107 | 0.041356 | -0.057571 | 0.038338 | 0.007064 | 0.081675 | 0.104945 | 0.075642 | 24.931 | No |
| rs4912610 | 5 | 141054240 | C/T | 0.066625 | 0.013631 | -0.081097 | 0.027509 | -0.046975 | 0.025622 | 0.009381 | 0.024380 | -0.001049 | 0.048728 | 0.003066 | 0.045243 | 23.890 | No |
| rs34688464 | 10 | 91802826 | G/A | -0.097928 | 0.020896 | 0.104927 | 0.041683 | 0.090259 | 0.038412 | 0.020333 | 0.037482 | 0.027090 | 0.073979 | -0.064115 | 0.069425 | 21.963 | No |
| rs1556059 | 13 | 36743924 | T/C | 0.054026 | 0.011816 | -0.066046 | 0.023873 | -0.041899 | 0.022013 | -0.030163 | 0.020720 | 0.016981 | 0.042772 | 0.035405 | 0.039795 | 20.906 | No |

**Table S658:** Number of children → Eczema (4 SNPs, 0 at the stricter selection threshold)

| | | | | Exposure | | | | | | Outcome | | | | | | | |
|---|---|---|---|---|---|---|---|---|---|---|---|---|---|---|---|---|---|
| SNP | Chr | Position (bp) | EA/OA | $\hat{\gamma}_o$ | SE | $\hat{\gamma}_f$ | SE | $\hat{\gamma}_m$ | SE | $\hat{\beta}_o$ | SE | $\hat{\beta}_f$ | SE | $\hat{\beta}_m$ | SE | $F$ | Strict |
| rs9833557 | 3 | 98221226 | C/A | -0.109478 | 0.021926 | 0.075751 | 0.044239 | 0.138107 | 0.041356 | 0.003145 | 0.004066 | 0.004223 | 0.008173 | -0.010700 | 0.007649 | 24.931 | No |
| rs4912610 | 5 | 141054240 | C/T | 0.066625 | 0.013631 | -0.081097 | 0.027509 | -0.046975 | 0.025622 | 0.000088 | 0.002527 | 0.000423 | 0.005084 | 0.000268 | 0.004715 | 23.890 | No |
| rs34688464 | 10 | 91802826 | G/A | -0.097928 | 0.020896 | 0.104927 | 0.041683 | 0.090259 | 0.038412 | 0.003584 | 0.003883 | 0.005558 | 0.007705 | -0.010358 | 0.007083 | 21.963 | No |
| rs1556059 | 13 | 36743924 | T/C | 0.054026 | 0.011816 | -0.066046 | 0.023873 | -0.041899 | 0.022013 | 0.000034 | 0.002200 | -0.000423 | 0.004413 | -0.000962 | 0.004061 | 20.906 | No |

**Table S659:** Number of children → Educational attainment (4 SNPs, 0 at the stricter selection threshold)

| | | | | Exposure | | | | | | Outcome | | | | | | | |
|---|---|---|---|---|---|---|---|---|---|---|---|---|---|---|---|---|---|
| SNP | Chr | Position (bp) | EA/OA | $\hat{\gamma}_o$ | SE | $\hat{\gamma}_f$ | SE | $\hat{\gamma}_m$ | SE | $\hat{\beta}_o$ | SE | $\hat{\beta}_f$ | SE | $\hat{\beta}_m$ | SE | $F$ | Strict |
| rs9833557 | 3 | 98221226 | C/A | -0.109478 | 0.021926 | 0.075751 | 0.044239 | 0.138107 | 0.041356 | -0.013494 | 0.020188 | 0.079596 | 0.040499 | -0.052868 | 0.038080 | 24.931 | No |
| rs4912610 | 5 | 141054240 | C/T | 0.066625 | 0.013631 | -0.081097 | 0.027509 | -0.046975 | 0.025622 | -0.003943 | 0.012584 | 0.008867 | 0.025244 | -0.012900 | 0.023510 | 23.890 | No |
| rs34688464 | 10 | 91802826 | G/A | -0.097928 | 0.020896 | 0.104927 | 0.041683 | 0.090259 | 0.038412 | 0.017973 | 0.019248 | -0.080617 | 0.038165 | 0.032259 | 0.035301 | 21.963 | No |
| rs1556059 | 13 | 36743924 | T/C | 0.054026 | 0.011816 | -0.066046 | 0.023873 | -0.041899 | 0.022013 | -0.016502 | 0.010779 | -0.001474 | 0.021753 | 0.018691 | 0.020167 | 20.906 | No |

**Table S660:** Number of children → Ever smoked (4 SNPs, 0 at the stricter selection threshold)

| | | | | Exposure | | | | | | Outcome | | | | | | | |
|---|---|---|---|---|---|---|---|---|---|---|---|---|---|---|---|---|---|
| SNP | Chr | Position (bp) | EA/OA | $\hat{\gamma}_o$ | SE | $\hat{\gamma}_f$ | SE | $\hat{\gamma}_m$ | SE | $\hat{\beta}_o$ | SE | $\hat{\beta}_f$ | SE | $\hat{\beta}_m$ | SE | $F$ | Strict |
| rs9833557 | 3 | 98221226 | C/A | -0.109478 | 0.021926 | 0.075751 | 0.044239 | 0.138107 | 0.041356 | -0.001465 | 0.010796 | 0.007343 | 0.022010 | 0.006036 | 0.020572 | 24.931 | No |
| rs4912610 | 5 | 141054240 | C/T | 0.066625 | 0.013631 | -0.081097 | 0.027509 | -0.046975 | 0.025622 | 0.008367 | 0.006729 | -0.003644 | 0.013694 | -0.009865 | 0.012764 | 23.890 | No |
| rs34688464 | 10 | 91802826 | G/A | -0.097928 | 0.020896 | 0.104927 | 0.041683 | 0.090259 | 0.038412 | 0.011325 | 0.010294 | -0.019749 | 0.020696 | -0.001626 | 0.019110 | 21.963 | No |
| rs1556059 | 13 | 36743924 | T/C | 0.054026 | 0.011816 | -0.066046 | 0.023873 | -0.041899 | 0.022013 | -0.000884 | 0.005820 | 0.009380 | 0.011869 | -0.007417 | 0.010954 | 20.906 | No |

**Table S661:** Number of children $\rightarrow$ Ever used cannabis (4 SNPs, 0 at the stricter selection threshold)

| | | | | Exposure | | | | | | Outcome | | | | | | | |
|---|---|---|---|---|---|---|---|---|---|---|---|---|---|---|---|---|---|
| SNP | Chr | Position (bp) | EA/OA | $\hat{\gamma}_o$ | SE | $\hat{\gamma}_f$ | SE | $\hat{\gamma}_m$ | SE | $\hat{\beta}_o$ | SE | $\hat{\beta}_f$ | SE | $\hat{\beta}_m$ | SE | $F$ | Strict |
| rs9833557 | 3 | 98221226 | C/A | -0.109478 | 0.021926 | 0.075751 | 0.044239 | 0.138107 | 0.041356 | -0.019138 | 0.014947 | 0.025090 | 0.032058 | 0.005997 | 0.029701 | 24.931 | No |
| rs4912610 | 5 | 141054240 | C/T | 0.066625 | 0.013631 | -0.081097 | 0.027509 | -0.046975 | 0.025622 | 0.000635 | 0.009512 | 0.009154 | 0.019107 | -0.009120 | 0.017742 | 23.890 | No |
| rs34688464 | 10 | 91802826 | G/A | -0.097928 | 0.020896 | 0.104927 | 0.041683 | 0.090259 | 0.038412 | 0.014397 | 0.014621 | -0.042194 | 0.028964 | 0.012166 | 0.027237 | 21.963 | No |
| rs1556059 | 13 | 36743924 | T/C | 0.054026 | 0.011816 | -0.066046 | 0.023873 | -0.041899 | 0.022013 | 0.001089 | 0.008078 | 0.022700 | 0.016737 | -0.025503 | 0.015583 | 20.906 | No |

**Table S662:** Number of children $\rightarrow$ $FEV_1$ (4 SNPs, 0 at the stricter selection threshold)

| | | | | Exposure | | | | | | Outcome | | | | | | | |
|---|---|---|---|---|---|---|---|---|---|---|---|---|---|---|---|---|---|
| SNP | Chr | Position (bp) | EA/OA | $\hat{\gamma}_o$ | SE | $\hat{\gamma}_f$ | SE | $\hat{\gamma}_m$ | SE | $\hat{\beta}_o$ | SE | $\hat{\beta}_f$ | SE | $\hat{\beta}_m$ | SE | $F$ | Strict |
| rs9833557 | 3 | 98221226 | C/A | -0.109478 | 0.021926 | 0.075751 | 0.044239 | 0.138107 | 0.041356 | 0.002796 | 0.020421 | 0.066838 | 0.040938 | -0.068978 | 0.038290 | 24.931 | No |
| rs4912610 | 5 | 141054240 | C/T | 0.066625 | 0.013631 | -0.081097 | 0.027509 | -0.046975 | 0.025622 | 0.000751 | 0.012683 | 0.005541 | 0.025514 | 0.002191 | 0.023760 | 23.890 | No |
| rs34688464 | 10 | 91802826 | G/A | -0.097928 | 0.020896 | 0.104927 | 0.041683 | 0.090259 | 0.038412 | -0.001962 | 0.019454 | -0.001591 | 0.038730 | 0.002353 | 0.035663 | 21.963 | No |
| rs1556059 | 13 | 36743924 | T/C | 0.054026 | 0.011816 | -0.066046 | 0.023873 | -0.041899 | 0.022013 | -0.008662 | 0.011015 | 0.020942 | 0.022220 | 0.001100 | 0.020468 | 20.906 | No |

**Table S663:** Number of children $\rightarrow$ Hay fever (4 SNPs, 0 at the stricter selection threshold)

| | | | | Exposure | | | | | | Outcome | | | | | | | |
|---|---|---|---|---|---|---|---|---|---|---|---|---|---|---|---|---|---|
| SNP | Chr | Position (bp) | EA/OA | $\hat{\gamma}_o$ | SE | $\hat{\gamma}_f$ | SE | $\hat{\gamma}_m$ | SE | $\hat{\beta}_o$ | SE | $\hat{\beta}_f$ | SE | $\hat{\beta}_m$ | SE | $F$ | Strict |
| rs9833557 | 3 | 98221226 | C/A | -0.109478 | 0.021926 | 0.075751 | 0.044239 | 0.138107 | 0.041356 | 0.014838 | 0.008808 | -0.015942 | 0.018251 | -0.013771 | 0.017148 | 24.931 | No |
| rs4912610 | 5 | 141054240 | C/T | 0.066625 | 0.013631 | -0.081097 | 0.027509 | -0.046975 | 0.025622 | -0.013113 | 0.005520 | 0.020133 | 0.011342 | 0.003943 | 0.010588 | 23.890 | No |
| rs34688464 | 10 | 91802826 | G/A | -0.097928 | 0.020896 | 0.104927 | 0.041683 | 0.090259 | 0.038412 | 0.001248 | 0.008441 | 0.009969 | 0.017242 | -0.013508 | 0.015985 | 21.963 | No |
| rs1556059 | 13 | 36743924 | T/C | 0.054026 | 0.011816 | -0.066046 | 0.023873 | -0.041899 | 0.022013 | -0.004989 | 0.004784 | 0.012802 | 0.009862 | -0.003694 | 0.009132 | 20.906 | No |

**Table S664:** Number of children $\rightarrow$ HDL cholesterol (4 SNPs, 0 at the stricter selection threshold)

| | | | | Exposure | | | | | | Outcome | | | | | | | |
|---|---|---|---|---|---|---|---|---|---|---|---|---|---|---|---|---|---|
| SNP | Chr | Position (bp) | EA/OA | $\hat{\gamma}_o$ | SE | $\hat{\gamma}_f$ | SE | $\hat{\gamma}_m$ | SE | $\hat{\beta}_o$ | SE | $\hat{\beta}_f$ | SE | $\hat{\beta}_m$ | SE | $F$ | Strict |
| rs9833557 | 3 | 98221226 | C/A | -0.109478 | 0.021926 | 0.075751 | 0.044239 | 0.138107 | 0.041356 | -0.014419 | 0.022938 | 0.008528 | 0.046660 | 0.020953 | 0.044093 | 24.931 | No |
| rs4912610 | 5 | 141054240 | C/T | 0.066625 | 0.013631 | -0.081097 | 0.027509 | -0.046975 | 0.025622 | -0.008686 | 0.014317 | 0.000565 | 0.029086 | 0.004814 | 0.027241 | 23.890 | No |
| rs34688464 | 10 | 91802826 | G/A | -0.097928 | 0.020896 | 0.104927 | 0.041683 | 0.090259 | 0.038412 | 0.003269 | 0.021870 | -0.038588 | 0.043707 | 0.031964 | 0.040199 | 21.963 | No |
| rs1556059 | 13 | 36743924 | T/C | 0.054026 | 0.011816 | -0.066046 | 0.023873 | -0.041899 | 0.022013 | -0.004075 | 0.012373 | -0.013236 | 0.025259 | 0.023062 | 0.023422 | 20.906 | No |

**Table S665:** Number of children $\rightarrow$ Height (4 SNPs, 0 at the stricter selection threshold)

| | | | | Exposure | | | | | | Outcome | | | | | | | |
|---|---|---|---|---|---|---|---|---|---|---|---|---|---|---|---|---|---|
| SNP | Chr | Position (bp) | EA/OA | $\hat{\gamma}_o$ | SE | $\hat{\gamma}_f$ | SE | $\hat{\gamma}_m$ | SE | $\hat{\beta}_o$ | SE | $\hat{\beta}_f$ | SE | $\hat{\beta}_m$ | SE | $F$ | Strict |
| rs9833557 | 3 | 98221226 | C/A | -0.109478 | 0.021926 | 0.075751 | 0.044239 | 0.138107 | 0.041356 | -0.040954 | 0.018258 | -0.018513 | 0.036299 | 0.086357 | 0.034218 | 24.931 | No |
| rs4912610 | 5 | 141054240 | C/T | 0.066625 | 0.013631 | -0.081097 | 0.027509 | -0.046975 | 0.025622 | 0.020173 | 0.011382 | 0.010209 | 0.022587 | -0.066038 | 0.021085 | 23.890 | No |
| rs34688464 | 10 | 91802826 | G/A | -0.097928 | 0.020896 | 0.104927 | 0.041683 | 0.090259 | 0.038412 | -0.002120 | 0.017395 | -0.039556 | 0.034268 | 0.029938 | 0.031639 | 21.963 | No |
| rs1556059 | 13 | 36743924 | T/C | 0.054026 | 0.011816 | -0.066046 | 0.023873 | -0.041899 | 0.022013 | 0.014818 | 0.009711 | -0.004385 | 0.019422 | -0.027105 | 0.018075 | 20.906 | No |

**Table S666:** Number of children $\rightarrow$ Hourly income (4 SNPs, 0 at the stricter selection threshold)

| | | | | Exposure | | | | | | Outcome | | | | | | | |
|---|---|---|---|---|---|---|---|---|---|---|---|---|---|---|---|---|---|
| SNP | Chr | Position (bp) | EA/OA | $\hat{\gamma}_o$ | SE | $\hat{\gamma}_f$ | SE | $\hat{\gamma}_m$ | SE | $\hat{\beta}_o$ | SE | $\hat{\beta}_f$ | SE | $\hat{\beta}_m$ | SE | $F$ | Strict |
| rs9833557 | 3 | 98221226 | C/A | -0.109478 | 0.021926 | 0.075751 | 0.044239 | 0.138107 | 0.041356 | 0.006267 | 0.026608 | 0.011948 | 0.049155 | -0.004107 | 0.045720 | 24.931 | No |
| rs4912610 | 5 | 141054240 | C/T | 0.066625 | 0.013631 | -0.081097 | 0.027509 | -0.046975 | 0.025622 | -0.021892 | 0.016501 | 0.000716 | 0.030706 | 0.026094 | 0.027984 | 23.890 | No |
| rs34688464 | 10 | 91802826 | G/A | -0.097928 | 0.020896 | 0.104927 | 0.041683 | 0.090259 | 0.038412 | 0.031652 | 0.025392 | -0.037752 | 0.046302 | -0.043276 | 0.042143 | 21.963 | No |
| rs1556059 | 13 | 36743924 | T/C | 0.054026 | 0.011816 | -0.066046 | 0.023873 | -0.041899 | 0.022013 | -0.018959 | 0.014239 | -0.015516 | 0.026504 | 0.035078 | 0.024095 | 20.906 | No |

**Table S667:** Number of children $\rightarrow$ Household income (4 SNPs, 0 at the stricter selection threshold)

| | | | | Exposure | | | | | | Outcome | | | | | | | |
|---|---|---|---|---|---|---|---|---|---|---|---|---|---|---|---|---|---|
| SNP | Chr | Position (bp) | EA/OA | $\hat{\gamma}_o$ | SE | $\hat{\gamma}_f$ | SE | $\hat{\gamma}_m$ | SE | $\hat{\beta}_o$ | SE | $\hat{\beta}_f$ | SE | $\hat{\beta}_m$ | SE | $F$ | Strict |
| rs9833557 | 3 | 98221226 | C/A | -0.109478 | 0.021926 | 0.075751 | 0.044239 | 0.138107 | 0.041356 | 0.000974 | 0.021543 | -0.035084 | 0.042775 | 0.057802 | 0.039800 | 24.931 | No |
| rs4912610 | 5 | 141054240 | C/T | 0.066625 | 0.013631 | -0.081097 | 0.027509 | -0.046975 | 0.025622 | 0.006833 | 0.013411 | 0.002288 | 0.026667 | -0.028312 | 0.024779 | 23.890 | No |
| rs34688464 | 10 | 91802826 | G/A | -0.097928 | 0.020896 | 0.104927 | 0.041683 | 0.090259 | 0.038412 | 0.014348 | 0.020469 | -0.026091 | 0.040250 | -0.006564 | 0.037044 | 21.963 | No |
| rs1556059 | 13 | 36743924 | T/C | 0.054026 | 0.011816 | -0.066046 | 0.023873 | -0.041899 | 0.022013 | 0.004099 | 0.011609 | -0.042594 | 0.023092 | 0.021381 | 0.021212 | 20.906 | No |

**Table S668:** Number of children $\rightarrow$ Migraine (4 SNPs, 0 at the stricter selection threshold)

| | | | | Exposure | | | | | | Outcome | | | | | | | |
|---|---|---|---|---|---|---|---|---|---|---|---|---|---|---|---|---|---|
| SNP | Chr | Position (bp) | EA/OA | $\hat{\gamma}_o$ | SE | $\hat{\gamma}_f$ | SE | $\hat{\gamma}_m$ | SE | $\hat{\beta}_o$ | SE | $\hat{\beta}_f$ | SE | $\hat{\beta}_m$ | SE | $F$ | Strict |
| rs9833557 | 3 | 98221226 | C/A | -0.109478 | 0.021926 | 0.075751 | 0.044239 | 0.138107 | 0.041356 | -0.010865 | 0.007029 | 0.011731 | 0.014226 | 0.012264 | 0.013309 | 24.931 | No |
| rs4912610 | 5 | 141054240 | C/T | 0.066625 | 0.013631 | -0.081097 | 0.027509 | -0.046975 | 0.025622 | 0.001858 | 0.004382 | -0.002359 | 0.008849 | -0.001539 | 0.008202 | 23.890 | No |
| rs34688464 | 10 | 91802826 | G/A | -0.097928 | 0.020896 | 0.104927 | 0.041683 | 0.090259 | 0.038412 | -0.010517 | 0.006694 | -0.003410 | 0.013252 | 0.023469 | 0.012271 | 21.963 | No |
| rs1556059 | 13 | 36743924 | T/C | 0.054026 | 0.011816 | -0.066046 | 0.023873 | -0.041899 | 0.022013 | 0.003846 | 0.003795 | -0.006804 | 0.007625 | 0.000852 | 0.007040 | 20.906 | No |

**Table S669:** Number of children $\rightarrow$ Morningness (4 SNPs, 0 at the stricter selection threshold)

| | | | | Exposure | | | | | | Outcome | | | | | | | |
|---|---|---|---|---|---|---|---|---|---|---|---|---|---|---|---|---|---|
| SNP | Chr | Position (bp) | EA/OA | $\hat{\gamma}_o$ | SE | $\hat{\gamma}_f$ | SE | $\hat{\gamma}_m$ | SE | $\hat{\beta}_o$ | SE | $\hat{\beta}_f$ | SE | $\hat{\beta}_m$ | SE | $F$ | Strict |
| rs9833557 | 3 | 98221226 | C/A | -0.109478 | 0.021926 | 0.075751 | 0.044239 | 0.138107 | 0.041356 | -0.003058 | 0.022115 | 0.021829 | 0.044630 | 0.011682 | 0.041704 | 24.931 | No |
| rs4912610 | 5 | 141054240 | C/T | 0.066625 | 0.013631 | -0.081097 | 0.027509 | -0.046975 | 0.025622 | -0.004766 | 0.013767 | 0.001141 | 0.027772 | 0.003958 | 0.025859 | 23.890 | No |
| rs34688464 | 10 | 91802826 | G/A | -0.097928 | 0.020896 | 0.104927 | 0.041683 | 0.090259 | 0.038412 | -0.012919 | 0.021083 | 0.020527 | 0.041956 | -0.004530 | 0.038696 | 21.963 | No |
| rs1556059 | 13 | 36743924 | T/C | 0.054026 | 0.011816 | -0.066046 | 0.023873 | -0.041899 | 0.022013 | 0.000802 | 0.011931 | -0.012699 | 0.024090 | 0.011799 | 0.022208 | 20.906 | No |

**Table S670:** Number of children $\rightarrow$ Myopia (4 SNPs, 0 at the stricter selection threshold)

| | | | | Exposure | | | | | | Outcome | | | | | | | |
|---|---|---|---|---|---|---|---|---|---|---|---|---|---|---|---|---|---|
| SNP | Chr | Position (bp) | EA/OA | $\hat{\gamma}_o$ | SE | $\hat{\gamma}_f$ | SE | $\hat{\gamma}_m$ | SE | $\hat{\beta}_o$ | SE | $\hat{\beta}_f$ | SE | $\hat{\beta}_m$ | SE | $F$ | Strict |
| rs9833557 | 3 | 98221226 | C/A | -0.109478 | 0.021926 | 0.075751 | 0.044239 | 0.138107 | 0.041356 | -0.000275 | 0.016377 | -0.011948 | 0.029046 | 0.009978 | 0.026022 | 24.931 | No |
| rs4912610 | 5 | 141054240 | C/T | 0.066625 | 0.013631 | -0.081097 | 0.027509 | -0.046975 | 0.025622 | -0.000704 | 0.010249 | 0.012731 | 0.018045 | -0.013929 | 0.016425 | 23.890 | No |
| rs34688464 | 10 | 91802826 | G/A | -0.097928 | 0.020896 | 0.104927 | 0.041683 | 0.090259 | 0.038412 | -0.010470 | 0.015961 | -0.015671 | 0.027762 | 0.029701 | 0.025560 | 21.963 | No |
| rs1556059 | 13 | 36743924 | T/C | 0.054026 | 0.011816 | -0.066046 | 0.023873 | -0.041899 | 0.022013 | -0.016750 | 0.008889 | 0.013773 | 0.015601 | 0.017811 | 0.014059 | 20.906 | No |

**Table S671:** Number of children $\rightarrow$ Neuroticism (4 SNPs, 0 at the stricter selection threshold)

| | | | | Exposure | | | | | | Outcome | | | | | | | |
|---|---|---|---|---|---|---|---|---|---|---|---|---|---|---|---|---|---|
| SNP | Chr | Position (bp) | EA/OA | $\hat{\gamma}_o$ | SE | $\hat{\gamma}_f$ | SE | $\hat{\gamma}_m$ | SE | $\hat{\beta}_o$ | SE | $\hat{\beta}_f$ | SE | $\hat{\beta}_m$ | SE | $F$ | Strict |
| rs9833557 | 3 | 98221226 | C/A | -0.109478 | 0.021926 | 0.075751 | 0.044239 | 0.138107 | 0.041356 | 0.003285 | 0.024393 | -0.064575 | 0.048411 | 0.069643 | 0.045073 | 24.931 | No |
| rs4912610 | 5 | 141054240 | C/T | 0.066625 | 0.013631 | -0.081097 | 0.027509 | -0.046975 | 0.025622 | -0.003403 | 0.015162 | 0.035440 | 0.030490 | -0.027503 | 0.028354 | 23.890 | No |
| rs34688464 | 10 | 91802826 | G/A | -0.097928 | 0.020896 | 0.104927 | 0.041683 | 0.090259 | 0.038412 | -0.004679 | 0.023291 | 0.040893 | 0.045716 | -0.032798 | 0.042071 | 21.963 | No |
| rs1556059 | 13 | 36743924 | T/C | 0.054026 | 0.011816 | -0.066046 | 0.023873 | -0.041899 | 0.022013 | -0.015646 | 0.013142 | 0.052262 | 0.026281 | -0.025347 | 0.024127 | 20.906 | No |

**Table S672:** Number of children $\rightarrow$ Non-HDL cholesterol (4 SNPs, 0 at the stricter selection threshold)

| | | | | Exposure | | | | | | Outcome | | | | | | | |
|---|---|---|---|---|---|---|---|---|---|---|---|---|---|---|---|---|---|
| SNP | Chr | Position (bp) | EA/OA | $\hat{\gamma}_o$ | SE | $\hat{\gamma}_f$ | SE | $\hat{\gamma}_m$ | SE | $\hat{\beta}_o$ | SE | $\hat{\beta}_f$ | SE | $\hat{\beta}_m$ | SE | $F$ | Strict |
| rs9833557 | 3 | 98221226 | C/A | -0.109478 | 0.021926 | 0.075751 | 0.044239 | 0.138107 | 0.041356 | -0.020055 | 0.022358 | 0.100048 | 0.045206 | -0.065470 | 0.042553 | 24.931 | No |
| rs4912610 | 5 | 141054240 | C/T | 0.066625 | 0.013631 | -0.081097 | 0.027509 | -0.046975 | 0.025622 | 0.012438 | 0.013909 | -0.055837 | 0.028238 | 0.034683 | 0.026323 | 23.890 | No |
| rs34688464 | 10 | 91802826 | G/A | -0.097928 | 0.020896 | 0.104927 | 0.041683 | 0.090259 | 0.038412 | -0.009248 | 0.021304 | 0.024384 | 0.042538 | -0.008288 | 0.039332 | 21.963 | No |
| rs1556059 | 13 | 36743924 | T/C | 0.054026 | 0.011816 | -0.066046 | 0.023873 | -0.041899 | 0.022013 | 0.014586 | 0.012012 | 0.007065 | 0.024444 | -0.020021 | 0.022642 | 20.906 | No |

**Table S673:** Number of children $\rightarrow$ Self-rated health (4 SNPs, 0 at the stricter selection threshold)

| | | | | Exposure | | | | | | Outcome | | | | | | | |
|---|---|---|---|---|---|---|---|---|---|---|---|---|---|---|---|---|---|
| SNP | Chr | Position (bp) | EA/OA | $\hat{\gamma}_o$ | SE | $\hat{\gamma}_f$ | SE | $\hat{\gamma}_m$ | SE | $\hat{\beta}_o$ | SE | $\hat{\beta}_f$ | SE | $\hat{\beta}_m$ | SE | $F$ | Strict |
| rs9833557 | 3 | 98221226 | C/A | -0.109478 | 0.021926 | 0.075751 | 0.044239 | 0.138107 | 0.041356 | 0.011173 | 0.022013 | 0.030721 | 0.044431 | -0.043071 | 0.041548 | 24.931 | No |
| rs4912610 | 5 | 141054240 | C/T | 0.066625 | 0.013631 | -0.081097 | 0.027509 | -0.046975 | 0.025622 | -0.011617 | 0.013697 | -0.003767 | 0.027622 | 0.021884 | 0.025718 | 23.890 | No |
| rs34688464 | 10 | 91802826 | G/A | -0.097928 | 0.020896 | 0.104927 | 0.041683 | 0.090259 | 0.038412 | 0.004602 | 0.020970 | -0.025339 | 0.041793 | 0.025297 | 0.038600 | 21.963 | No |
| rs1556059 | 13 | 36743924 | T/C | 0.054026 | 0.011816 | -0.066046 | 0.023873 | -0.041899 | 0.022013 | 0.005462 | 0.011858 | -0.038013 | 0.023939 | 0.035633 | 0.022079 | 20.906 | No |

**Table S674:** Number of children $\rightarrow$ Subjective well-being (4 SNPs, 0 at the stricter selection threshold)

| | | | | Exposure | | | | | | Outcome | | | | | | | |
|---|---|---|---|---|---|---|---|---|---|---|---|---|---|---|---|---|---|
| SNP | Chr | Position (bp) | EA/OA | $\hat{\gamma}_o$ | SE | $\hat{\gamma}_f$ | SE | $\hat{\gamma}_m$ | SE | $\hat{\beta}_o$ | SE | $\hat{\beta}_f$ | SE | $\hat{\beta}_m$ | SE | $F$ | Strict |
| rs9833557 | 3 | 98221226 | C/A | -0.109478 | 0.021926 | 0.075751 | 0.044239 | 0.138107 | 0.041356 | 0.057900 | 0.034874 | -0.129421 | 0.070175 | 0.024801 | 0.064629 | 24.931 | No |
| rs4912610 | 5 | 141054240 | C/T | 0.066625 | 0.013631 | -0.081097 | 0.027509 | -0.046975 | 0.025622 | -0.016992 | 0.022198 | -0.036937 | 0.044297 | 0.060713 | 0.041439 | 23.890 | No |
| rs34688464 | 10 | 91802826 | G/A | -0.097928 | 0.020896 | 0.104927 | 0.041683 | 0.090259 | 0.038412 | 0.053172 | 0.034179 | -0.068272 | 0.066507 | -0.011748 | 0.061438 | 21.963 | No |
| rs1556059 | 13 | 36743924 | T/C | 0.054026 | 0.011816 | -0.066046 | 0.023873 | -0.041899 | 0.022013 | -0.003988 | 0.019061 | -0.015764 | 0.038074 | 0.044576 | 0.034890 | 20.906 | No |

**Table S675:** Number of children $\rightarrow$ Systolic blood pressure (4 SNPs, 0 at the stricter selection threshold)

| | | | | Exposure | | | | | | Outcome | | | | | | | |
|---|---|---|---|---|---|---|---|---|---|---|---|---|---|---|---|---|---|
| SNP | Chr | Position (bp) | EA/OA | $\hat{\gamma}_o$ | SE | $\hat{\gamma}_f$ | SE | $\hat{\gamma}_m$ | SE | $\hat{\beta}_o$ | SE | $\hat{\beta}_f$ | SE | $\hat{\beta}_m$ | SE | $F$ | Strict |
| rs9833557 | 3 | 98221226 | C/A | -0.109478 | 0.021926 | 0.075751 | 0.044239 | 0.138107 | 0.041356 | -0.006699 | 0.021968 | 0.017873 | 0.044526 | -0.008004 | 0.041704 | 24.931 | No |
| rs4912610 | 5 | 141054240 | C/T | 0.066625 | 0.013631 | -0.081097 | 0.027509 | -0.046975 | 0.025622 | 0.009154 | 0.013692 | -0.007163 | 0.027791 | -0.005145 | 0.025877 | 23.890 | No |
| rs34688464 | 10 | 91802826 | G/A | -0.097928 | 0.020896 | 0.104927 | 0.041683 | 0.090259 | 0.038412 | 0.014656 | 0.020964 | -0.025565 | 0.041942 | -0.028481 | 0.038755 | 21.963 | No |
| rs1556059 | 13 | 36743924 | T/C | 0.054026 | 0.011816 | -0.066046 | 0.023873 | -0.041899 | 0.022013 | 0.002550 | 0.011816 | 0.031542 | 0.024044 | -0.038570 | 0.022206 | 20.906 | No |

### Self-rated health

**Table S676:** Self-rated health $\rightarrow$ Age at first birth (7 SNPs, 0 at the stricter selection threshold)

| | | | | Exposure | | | | | | Outcome | | | | | | | |
|---|---|---|---|---|---|---|---|---|---|---|---|---|---|---|---|---|---|
| SNP | Chr | Position (bp) | EA/OA | $\hat{\gamma}_o$ | SE | $\hat{\gamma}_f$ | SE | $\hat{\gamma}_m$ | SE | $\hat{\beta}_o$ | SE | $\hat{\beta}_f$ | SE | $\hat{\beta}_m$ | SE | $F$ | Strict |
| rs6757022 | 2 | 68160635 | T/C | 0.053985 | 0.011122 | -0.043238 | 0.022185 | -0.066824 | 0.020786 | -0.007988 | 0.017195 | 0.014148 | 0.035696 | -0.000254 | 0.033414 | 23.560 | No |
| rs77167103 | 2 | 216448804 | G/A | -0.131086 | 0.027923 | 0.106557 | 0.057379 | 0.148033 | 0.053994 | -0.056745 | 0.042504 | 0.035675 | 0.088679 | 0.055862 | 0.082503 | 22.039 | No |
| rs11914916 | 3 | 63230909 | A/C | -0.051829 | 0.010592 | 0.086625 | 0.021461 | 0.009611 | 0.019481 | 0.028732 | 0.016304 | -0.026134 | 0.034453 | -0.035628 | 0.030932 | 23.944 | No |
| rs115777037 | 3 | 119062265 | G/A | -0.181245 | 0.038794 | 0.231287 | 0.079005 | 0.121827 | 0.074458 | 0.036294 | 0.059112 | -0.006488 | 0.128536 | -0.024054 | 0.123879 | 21.827 | No |
| rs1233388 | 6 | 29553727 | G/A | -0.058264 | 0.012576 | 0.027292 | 0.025153 | 0.081196 | 0.023288 | -0.005498 | 0.019400 | 0.018338 | 0.040030 | -0.022708 | 0.037163 | 21.464 | No |
| rs11114033 | 12 | 109099784 | A/G | -0.052551 | 0.010913 | 0.066205 | 0.021784 | 0.026148 | 0.019813 | -0.030189 | 0.016852 | 0.012571 | 0.035341 | 0.058419 | 0.031941 | 23.189 | No |
| rs2092880 | 20 | 1381939 | G/T | 0.057124 | 0.012176 | -0.059385 | 0.024572 | -0.051213 | 0.022655 | 0.004103 | 0.018476 | 0.031951 | 0.040312 | -0.020354 | 0.037047 | 22.010 | No |

**Table S677:** Self-rated health $\rightarrow$ Age at menarche (7 SNPs, 0 at the stricter selection threshold)

| | | | | Exposure | | | | | | Outcome | | | | | | | |
|---|---|---|---|---|---|---|---|---|---|---|---|---|---|---|---|---|---|
| SNP | Chr | Position (bp) | EA/OA | $\hat{\gamma}_o$ | SE | $\hat{\gamma}_f$ | SE | $\hat{\gamma}_m$ | SE | $\hat{\beta}_o$ | SE | $\hat{\beta}_f$ | SE | $\hat{\beta}_m$ | SE | $F$ | Strict |
| rs6757022 | 2 | 68160635 | T/C | 0.053985 | 0.011122 | -0.043238 | 0.022185 | -0.066824 | 0.020786 | 0.010443 | 0.014736 | 0.030327 | 0.029136 | -0.040426 | 0.027060 | 23.560 | No |
| rs77167103 | 2 | 216448804 | G/A | -0.131086 | 0.027923 | 0.106557 | 0.057379 | 0.148033 | 0.053994 | -0.073602 | 0.036305 | 0.161334 | 0.073993 | -0.019061 | 0.068797 | 22.039 | No |
| rs11914916 | 3 | 63230909 | A/C | -0.051829 | 0.010592 | 0.086625 | 0.021461 | 0.009611 | 0.019481 | -0.005013 | 0.013971 | 0.028290 | 0.028096 | -0.013195 | 0.025275 | 23.944 | No |
| rs115777037 | 3 | 119062265 | G/A | -0.181245 | 0.038794 | 0.231287 | 0.079005 | 0.121827 | 0.074458 | 0.024324 | 0.051327 | -0.150142 | 0.107940 | 0.107276 | 0.102110 | 21.827 | No |
| rs1233388 | 6 | 29553727 | G/A | -0.058264 | 0.012576 | 0.027292 | 0.025153 | 0.081196 | 0.023288 | -0.027939 | 0.016669 | 0.009408 | 0.032744 | 0.066195 | 0.030278 | 21.464 | No |
| rs11114033 | 12 | 109099784 | A/G | -0.052551 | 0.010913 | 0.066205 | 0.021784 | 0.026148 | 0.019813 | -0.023520 | 0.014438 | -0.012136 | 0.028716 | 0.046136 | 0.025737 | 23.189 | No |
| rs2092880 | 20 | 1381939 | G/T | 0.057124 | 0.012176 | -0.059385 | 0.024572 | -0.051213 | 0.022655 | -0.008508 | 0.015917 | 0.004128 | 0.032456 | 0.014454 | 0.029650 | 22.010 | No |

**Table S678:** Self-rated health $\rightarrow$ Asthma (7 SNPs, 0 at the stricter selection threshold)

| | | | | Exposure | | | | | | Outcome | | | | | | | |
|---|---|---|---|---|---|---|---|---|---|---|---|---|---|---|---|---|---|
| SNP | Chr | Position (bp) | EA/OA | $\hat{\gamma}_o$ | SE | $\hat{\gamma}_f$ | SE | $\hat{\gamma}_m$ | SE | $\hat{\beta}_o$ | SE | $\hat{\beta}_f$ | SE | $\hat{\beta}_m$ | SE | $F$ | Strict |
| rs6757022 | 2 | 68160635 | T/C | 0.053985 | 0.011122 | -0.043238 | 0.022185 | -0.066824 | 0.020786 | -0.006191 | 0.004140 | 0.003165 | 0.008258 | 0.011050 | 0.007736 | 23.560 | No |
| rs77167103 | 2 | 216448804 | G/A | -0.131086 | 0.027923 | 0.106557 | 0.057379 | 0.148033 | 0.053994 | 0.013825 | 0.010397 | -0.004319 | 0.021385 | -0.032510 | 0.020094 | 22.039 | No |
| rs11914916 | 3 | 63230909 | A/C | -0.051829 | 0.010592 | 0.086625 | 0.021461 | 0.009611 | 0.019481 | -0.000692 | 0.003960 | -0.001508 | 0.008001 | 0.005063 | 0.007256 | 23.944 | No |
| rs115777037 | 3 | 119062265 | G/A | -0.181245 | 0.038794 | 0.231287 | 0.079005 | 0.121827 | 0.074458 | 0.009699 | 0.014438 | -0.007734 | 0.029418 | -0.011647 | 0.027708 | 21.827 | No |
| rs1233388 | 6 | 29553727 | G/A | -0.058264 | 0.012576 | 0.027292 | 0.025153 | 0.081196 | 0.023288 | 0.001702 | 0.004689 | -0.000612 | 0.009369 | -0.010940 | 0.008669 | 21.464 | No |
| rs11114033 | 12 | 109099784 | A/G | -0.052551 | 0.010913 | 0.066205 | 0.021784 | 0.026148 | 0.019813 | 0.002385 | 0.004076 | -0.001703 | 0.008116 | -0.008621 | 0.007380 | 23.189 | No |
| rs2092880 | 20 | 1381939 | G/T | 0.057124 | 0.012176 | -0.059385 | 0.024572 | -0.051213 | 0.022655 | 0.002817 | 0.004544 | -0.005630 | 0.009139 | -0.000170 | 0.008414 | 22.010 | No |

**Table S679:** Self-rated health → BMI (7 SNPs, 0 at the stricter selection threshold)

| | | | | Exposure | | | | | | Outcome | | | | | | | |
|---|---|---|---|---|---|---|---|---|---|---|---|---|---|---|---|---|---|
| SNP | Chr | Position (bp) | EA/OA | $\hat{\gamma}_o$ | SE | $\hat{\gamma}_f$ | SE | $\hat{\gamma}_m$ | SE | $\hat{\beta}_o$ | SE | $\hat{\beta}_f$ | SE | $\hat{\beta}_m$ | SE | $F$ | Strict |
| rs6757022 | 2 | 68160635 | T/C | 0.053985 | 0.011122 | -0.043238 | 0.022185 | -0.066824 | 0.020786 | 0.003291 | 0.010773 | 0.008771 | 0.021565 | -0.006739 | 0.020229 | 23.560 | No |
| rs77167103 | 2 | 216448804 | G/A | -0.131086 | 0.027923 | 0.106557 | 0.057379 | 0.148033 | 0.053994 | 0.016524 | 0.027013 | 0.066543 | 0.055737 | -0.102738 | 0.052508 | 22.039 | No |
| rs11914916 | 3 | 63230909 | A/C | -0.051829 | 0.010592 | 0.086625 | 0.021461 | 0.009611 | 0.019481 | 0.009427 | 0.010165 | -0.024431 | 0.020816 | 0.000532 | 0.018938 | 23.944 | No |
| rs115777037 | 3 | 119062265 | G/A | -0.181245 | 0.038794 | 0.231287 | 0.079005 | 0.121827 | 0.074458 | 0.018537 | 0.037486 | 0.023134 | 0.076785 | -0.077953 | 0.072432 | 21.827 | No |
| rs1233388 | 6 | 29553727 | G/A | -0.058264 | 0.012576 | 0.027292 | 0.025153 | 0.081196 | 0.023288 | 0.016707 | 0.012164 | -0.011303 | 0.024474 | -0.027299 | 0.022694 | 21.464 | No |
| rs11114033 | 12 | 109099784 | A/G | -0.052551 | 0.010913 | 0.066205 | 0.021784 | 0.026148 | 0.019813 | 0.014577 | 0.010483 | -0.022158 | 0.021116 | -0.007672 | 0.019245 | 23.189 | No |
| rs2092880 | 20 | 1381939 | G/T | 0.057124 | 0.012176 | -0.059385 | 0.024572 | -0.051213 | 0.022655 | -0.021580 | 0.011720 | 0.023026 | 0.023838 | 0.014889 | 0.022018 | 22.010 | No |

**Table S680:** Self-rated health → Cigarettes per day (7 SNPs, 0 at the stricter selection threshold)

| | | | | Exposure | | | | | | Outcome | | | | | | | |
|---|---|---|---|---|---|---|---|---|---|---|---|---|---|---|---|---|---|
| SNP | Chr | Position (bp) | EA/OA | $\hat{\gamma}_o$ | SE | $\hat{\gamma}_f$ | SE | $\hat{\gamma}_m$ | SE | $\hat{\beta}_o$ | SE | $\hat{\beta}_f$ | SE | $\hat{\beta}_m$ | SE | $F$ | Strict |
| rs6757022 | 2 | 68160635 | T/C | 0.053985 | 0.011122 | -0.043238 | 0.022185 | -0.066824 | 0.020786 | -0.049152 | 0.020184 | 0.103041 | 0.042445 | -0.005482 | 0.039303 | 23.560 | No |
| rs77167103 | 2 | 216448804 | G/A | -0.131086 | 0.027923 | 0.106557 | 0.057379 | 0.148033 | 0.053994 | -0.088019 | 0.051606 | 0.173460 | 0.113210 | -0.007601 | 0.108352 | 22.039 | No |
| rs11914916 | 3 | 63230909 | A/C | -0.051829 | 0.010592 | 0.086625 | 0.021461 | 0.009611 | 0.019481 | -0.001262 | 0.019038 | -0.026123 | 0.041316 | 0.027311 | 0.037479 | 23.944 | No |
| rs115777037 | 3 | 119062265 | G/A | -0.181245 | 0.038794 | 0.231287 | 0.079005 | 0.121827 | 0.074458 | 0.109390 | 0.071678 | -0.108383 | 0.162539 | -0.092329 | 0.146592 | 21.827 | No |
| rs1233388 | 6 | 29553727 | G/A | -0.058264 | 0.012576 | 0.027292 | 0.025153 | 0.081196 | 0.023288 | -0.026203 | 0.022733 | -0.022928 | 0.047721 | 0.056781 | 0.044655 | 21.464 | No |
| rs11114033 | 12 | 109099784 | A/G | -0.052551 | 0.010913 | 0.066205 | 0.021784 | 0.026148 | 0.019813 | -0.001184 | 0.019756 | -0.008515 | 0.041563 | 0.005080 | 0.037937 | 23.189 | No |
| rs2092880 | 20 | 1381939 | G/T | 0.057124 | 0.012176 | -0.059385 | 0.024572 | -0.051213 | 0.022655 | 0.031011 | 0.022238 | -0.019139 | 0.047394 | -0.035463 | 0.043857 | 22.010 | No |

**Table S681:** Self-rated health → Cognitive performance (7 SNPs, 0 at the stricter selection threshold)

| | | | | Exposure | | | | | | Outcome | | | | | | | |
|---|---|---|---|---|---|---|---|---|---|---|---|---|---|---|---|---|---|
| SNP | Chr | Position (bp) | EA/OA | $\hat{\gamma}_o$ | SE | $\hat{\gamma}_f$ | SE | $\hat{\gamma}_m$ | SE | $\hat{\beta}_o$ | SE | $\hat{\beta}_f$ | SE | $\hat{\beta}_m$ | SE | $F$ | Strict |
| rs6757022 | 2 | 68160635 | T/C | 0.053985 | 0.011122 | -0.043238 | 0.022185 | -0.066824 | 0.020786 | 0.002022 | 0.017114 | 0.022417 | 0.034133 | -0.015316 | 0.032282 | 23.560 | No |
| rs77167103 | 2 | 216448804 | G/A | -0.131086 | 0.027923 | 0.106557 | 0.057379 | 0.148033 | 0.053994 | 0.018814 | 0.044035 | 0.025876 | 0.090796 | -0.039276 | 0.086216 | 22.039 | No |
| rs11914916 | 3 | 63230909 | A/C | -0.051829 | 0.010592 | 0.086625 | 0.021461 | 0.009611 | 0.019481 | -0.007752 | 0.016273 | -0.015899 | 0.032562 | 0.034594 | 0.029757 | 23.944 | No |
| rs115777037 | 3 | 119062265 | G/A | -0.181245 | 0.038794 | 0.231287 | 0.079005 | 0.121827 | 0.074458 | -0.031993 | 0.059222 | 0.064408 | 0.119646 | 0.041526 | 0.114735 | 21.827 | No |
| rs1233388 | 6 | 29553727 | G/A | -0.058264 | 0.012576 | 0.027292 | 0.025153 | 0.081196 | 0.023288 | -0.013499 | 0.019821 | -0.044005 | 0.038722 | 0.050612 | 0.036223 | 21.464 | No |
| rs11114033 | 12 | 109099784 | A/G | -0.052551 | 0.010913 | 0.066205 | 0.021784 | 0.026148 | 0.019813 | -0.016343 | 0.016983 | 0.081492 | 0.032658 | -0.030357 | 0.029986 | 23.189 | No |
| rs2092880 | 20 | 1381939 | G/T | 0.057124 | 0.012176 | -0.059385 | 0.024572 | -0.051213 | 0.022655 | -0.013897 | 0.019145 | 0.080464 | 0.037601 | -0.069088 | 0.034482 | 22.010 | No |

**Table S682:** Self-rated health → Depressive symptoms (7 SNPs, 0 at the stricter selection threshold)

| | | | | Exposure | | | | | | Outcome | | | | | | | |
|---|---|---|---|---|---|---|---|---|---|---|---|---|---|---|---|---|---|
| SNP | Chr | Position (bp) | EA/OA | $\hat{\gamma}_o$ | SE | $\hat{\gamma}_f$ | SE | $\hat{\gamma}_m$ | SE | $\hat{\beta}_o$ | SE | $\hat{\beta}_f$ | SE | $\hat{\beta}_m$ | SE | $F$ | Strict |
| rs6757022 | 2 | 68160635 | T/C | 0.053985 | 0.011122 | -0.043238 | 0.022185 | -0.066824 | 0.020786 | -0.011247 | 0.011511 | 0.031025 | 0.022875 | -0.016589 | 0.021434 | 23.560 | No |
| rs77167103 | 2 | 216448804 | G/A | -0.131086 | 0.027923 | 0.106557 | 0.057379 | 0.148033 | 0.053994 | 0.038559 | 0.028723 | -0.040723 | 0.059315 | -0.023715 | 0.055588 | 22.039 | No |
| rs11914916 | 3 | 63230909 | A/C | -0.051829 | 0.010592 | 0.086625 | 0.021461 | 0.009611 | 0.019481 | 0.037106 | 0.011016 | -0.042502 | 0.022290 | -0.025678 | 0.020205 | 23.944 | No |
| rs115777037 | 3 | 119062265 | G/A | -0.181245 | 0.038794 | 0.231287 | 0.079005 | 0.121827 | 0.074458 | 0.035284 | 0.040259 | -0.019126 | 0.082014 | -0.082714 | 0.077184 | 21.827 | No |
| rs1233388 | 6 | 29553727 | G/A | -0.058264 | 0.012576 | 0.027292 | 0.025153 | 0.081196 | 0.023288 | 0.037410 | 0.013020 | 0.004927 | 0.026035 | -0.055345 | 0.024055 | 21.464 | No |
| rs11114033 | 12 | 109099784 | A/G | -0.052551 | 0.010913 | 0.066205 | 0.021784 | 0.026148 | 0.019813 | 0.033461 | 0.011320 | -0.040144 | 0.022498 | -0.026762 | 0.020483 | 23.189 | No |
| rs2092880 | 20 | 1381939 | G/T | 0.057124 | 0.012176 | -0.059385 | 0.024572 | -0.051213 | 0.022655 | -0.031785 | 0.012669 | 0.029783 | 0.025514 | 0.036679 | 0.023480 | 22.010 | No |

**Table S683:** Self-rated health → Diastolic blood pressure (7 SNPs, 0 at the stricter selection threshold)

| | | | | Exposure | | | | | | Outcome | | | | | | | |
|---|---|---|---|---|---|---|---|---|---|---|---|---|---|---|---|---|---|
| SNP | Chr | Position (bp) | EA/OA | $\hat{\gamma}_o$ | SE | $\hat{\gamma}_f$ | SE | $\hat{\gamma}_m$ | SE | $\hat{\beta}_o$ | SE | $\hat{\beta}_f$ | SE | $\hat{\beta}_m$ | SE | $F$ | Strict |
| rs6757022 | 2 | 68160635 | T/C | 0.053985 | 0.011122 | -0.043238 | 0.022185 | -0.066824 | 0.020786 | -0.012310 | 0.011113 | 0.029408 | 0.022367 | -0.018079 | 0.020994 | 23.560 | No |
| rs77167103 | 2 | 216448804 | G/A | -0.131086 | 0.027923 | 0.106557 | 0.057379 | 0.148033 | 0.053994 | -0.053670 | 0.027861 | 0.109808 | 0.057895 | -0.016261 | 0.054497 | 22.039 | No |
| rs11914916 | 3 | 63230909 | A/C | -0.051829 | 0.010592 | 0.086625 | 0.021461 | 0.009611 | 0.019481 | -0.007201 | 0.010546 | 0.016443 | 0.021613 | -0.003033 | 0.019654 | 23.944 | No |
| rs115777037 | 3 | 119062265 | G/A | -0.181245 | 0.038794 | 0.231287 | 0.079005 | 0.121827 | 0.074458 | -0.023055 | 0.038702 | 0.078649 | 0.079608 | -0.018477 | 0.074964 | 21.827 | No |
| rs1233388 | 6 | 29553727 | G/A | -0.058264 | 0.012576 | 0.027292 | 0.025153 | 0.081196 | 0.023288 | 0.002045 | 0.012597 | -0.024983 | 0.025371 | 0.009229 | 0.023505 | 21.464 | No |
| rs11114033 | 12 | 109099784 | A/G | -0.052551 | 0.010913 | 0.066205 | 0.021784 | 0.026148 | 0.019813 | 0.010045 | 0.010858 | -0.035120 | 0.021946 | 0.017868 | 0.020012 | 23.189 | No |
| rs2092880 | 20 | 1381939 | G/T | 0.057124 | 0.012176 | -0.059385 | 0.024572 | -0.051213 | 0.022655 | -0.002807 | 0.012139 | 0.009348 | 0.024722 | -0.010480 | 0.022807 | 22.010 | No |

**Table S684:** Self-rated health → Drinks per week (7 SNPs, 0 at the stricter selection threshold)

| | | | | Exposure | | | | | | Outcome | | | | | | | |
|---|---|---|---|---|---|---|---|---|---|---|---|---|---|---|---|---|---|
| SNP | Chr | Position (bp) | EA/OA | $\hat{\gamma}_o$ | SE | $\hat{\gamma}_f$ | SE | $\hat{\gamma}_m$ | SE | $\hat{\beta}_o$ | SE | $\hat{\beta}_f$ | SE | $\hat{\beta}_m$ | SE | $F$ | Strict |
| rs6757022 | 2 | 68160635 | T/C | 0.053985 | 0.011122 | -0.043238 | 0.022185 | -0.066824 | 0.020786 | 0.001338 | 0.019699 | 0.036421 | 0.040285 | -0.039803 | 0.037843 | 23.560 | No |
| rs77167103 | 2 | 216448804 | G/A | -0.131086 | 0.027923 | 0.106557 | 0.057379 | 0.148033 | 0.053994 | -0.048290 | 0.048770 | -0.051033 | 0.096428 | 0.146620 | 0.094058 | 22.039 | No |
| rs11914916 | 3 | 63230909 | A/C | -0.051829 | 0.010592 | 0.086625 | 0.021461 | 0.009611 | 0.019481 | -0.008376 | 0.018575 | 0.023386 | 0.037833 | -0.001142 | 0.034674 | 23.944 | No |
| rs115777037 | 3 | 119062265 | G/A | -0.181245 | 0.038794 | 0.231287 | 0.079005 | 0.121827 | 0.074458 | 0.031517 | 0.070426 | -0.120798 | 0.143254 | 0.071949 | 0.132696 | 21.827 | No |
| rs1233388 | 6 | 29553727 | G/A | -0.058264 | 0.012576 | 0.027292 | 0.025153 | 0.081196 | 0.023288 | -0.042355 | 0.021833 | 0.014581 | 0.044152 | 0.065949 | 0.041260 | 21.464 | No |
| rs11114033 | 12 | 109099784 | A/G | -0.052551 | 0.010913 | 0.066205 | 0.021784 | 0.026148 | 0.019813 | 0.002075 | 0.019329 | 0.006559 | 0.037673 | -0.005844 | 0.033957 | 23.189 | No |
| rs2092880 | 20 | 1381939 | G/T | 0.057124 | 0.012176 | -0.059385 | 0.024572 | -0.051213 | 0.022655 | 0.002935 | 0.021667 | 0.076174 | 0.043537 | -0.077996 | 0.040447 | 22.010 | No |

**Table S685:** Self-rated health $\rightarrow$ Eczema (7 SNPs, 0 at the stricter selection threshold)

| | | | | Exposure | | | | | | Outcome | | | | | | | |
|---|---|---|---|---|---|---|---|---|---|---|---|---|---|---|---|---|---|
| SNP | Chr | Position (bp) | EA/OA | $\hat{\gamma}_o$ | SE | $\hat{\gamma}_f$ | SE | $\hat{\gamma}_m$ | SE | $\hat{\beta}_o$ | SE | $\hat{\beta}_f$ | SE | $\hat{\beta}_m$ | SE | $F$ | Strict |
| rs6757022 | 2 | 68160635 | T/C | 0.053985 | 0.011122 | -0.043238 | 0.022185 | -0.066824 | 0.020786 | -0.000702 | 0.002058 | -0.003552 | 0.004117 | 0.006109 | 0.003846 | 23.560 | No |
| rs77167103 | 2 | 216448804 | G/A | -0.131086 | 0.027923 | 0.106557 | 0.057379 | 0.148033 | 0.053994 | -0.001925 | 0.005145 | 0.004696 | 0.010608 | -0.001460 | 0.009973 | 22.039 | No |
| rs11914916 | 3 | 63230909 | A/C | -0.051829 | 0.010592 | 0.086625 | 0.021461 | 0.009611 | 0.019481 | -0.003464 | 0.001971 | 0.009472 | 0.003971 | -0.003249 | 0.003594 | 23.944 | No |
| rs115777037 | 3 | 119062265 | G/A | -0.181245 | 0.038794 | 0.231287 | 0.079005 | 0.121827 | 0.074458 | 0.001515 | 0.007226 | 0.015706 | 0.014719 | -0.024961 | 0.014033 | 21.827 | No |
| rs1233388 | 6 | 29553727 | G/A | -0.058264 | 0.012576 | 0.027292 | 0.025153 | 0.081196 | 0.023288 | -0.003809 | 0.002326 | 0.001461 | 0.004645 | 0.005430 | 0.004295 | 21.464 | No |
| rs11114033 | 12 | 109099784 | A/G | -0.052551 | 0.010913 | 0.066205 | 0.021784 | 0.026148 | 0.019813 | -0.002318 | 0.002028 | 0.005749 | 0.004014 | -0.001366 | 0.003636 | 23.189 | No |
| rs2092880 | 20 | 1381939 | G/T | 0.057124 | 0.012176 | -0.059385 | 0.024572 | -0.051213 | 0.022655 | 0.001344 | 0.002257 | -0.003547 | 0.004551 | 0.000372 | 0.004179 | 22.010 | No |

**Table S686:** Self-rated health $\rightarrow$ Educational attainment (7 SNPs, 0 at the stricter selection threshold)

| | | | | Exposure | | | | | | Outcome | | | | | | | |
|---|---|---|---|---|---|---|---|---|---|---|---|---|---|---|---|---|---|
| SNP | Chr | Position (bp) | EA/OA | $\hat{\gamma}_o$ | SE | $\hat{\gamma}_f$ | SE | $\hat{\gamma}_m$ | SE | $\hat{\beta}_o$ | SE | $\hat{\beta}_f$ | SE | $\hat{\beta}_m$ | SE | $F$ | Strict |
| rs6757022 | 2 | 68160635 | T/C | 0.053985 | 0.011122 | -0.043238 | 0.022185 | -0.066824 | 0.020786 | -0.004181 | 0.010230 | -0.010183 | 0.020273 | 0.016200 | 0.019056 | 23.560 | No |
| rs77167103 | 2 | 216448804 | G/A | -0.131086 | 0.027923 | 0.106557 | 0.057379 | 0.148033 | 0.053994 | 0.009962 | 0.025650 | 0.000062 | 0.052437 | -0.017511 | 0.049539 | 22.039 | No |
| rs11914916 | 3 | 63230909 | A/C | -0.051829 | 0.010592 | 0.086625 | 0.021461 | 0.009611 | 0.019481 | -0.018018 | 0.009591 | 0.020032 | 0.019502 | 0.018189 | 0.017774 | 23.944 | No |
| rs115777037 | 3 | 119062265 | G/A | -0.181245 | 0.038794 | 0.231287 | 0.079005 | 0.121827 | 0.074458 | 0.032891 | 0.035659 | -0.100783 | 0.072206 | 0.053390 | 0.068233 | 21.827 | No |
| rs1233388 | 6 | 29553727 | G/A | -0.058264 | 0.012576 | 0.027292 | 0.025153 | 0.081196 | 0.023288 | 0.005547 | 0.011545 | 0.018404 | 0.022956 | -0.040513 | 0.021326 | 21.464 | No |
| rs11114033 | 12 | 109099784 | A/G | -0.052551 | 0.010913 | 0.066205 | 0.021784 | 0.026148 | 0.019813 | 0.002806 | 0.009889 | 0.023464 | 0.019779 | -0.011999 | 0.018070 | 23.189 | No |
| rs2092880 | 20 | 1381939 | G/T | 0.057124 | 0.012176 | -0.059385 | 0.024572 | -0.051213 | 0.022655 | -0.001734 | 0.011078 | -0.017660 | 0.022307 | 0.017803 | 0.020639 | 22.010 | No |

**Table S687:** Self-rated health $\rightarrow$ Ever smoked (7 SNPs, 0 at the stricter selection threshold)

| | | | | Exposure | | | | | | Outcome | | | | | | | |
|---|---|---|---|---|---|---|---|---|---|---|---|---|---|---|---|---|---|
| SNP | Chr | Position (bp) | EA/OA | $\hat{\gamma}_o$ | SE | $\hat{\gamma}_f$ | SE | $\hat{\gamma}_m$ | SE | $\hat{\beta}_o$ | SE | $\hat{\beta}_f$ | SE | $\hat{\beta}_m$ | SE | $F$ | Strict |
| rs6757022 | 2 | 68160635 | T/C | 0.053985 | 0.011122 | -0.043238 | 0.022185 | -0.066824 | 0.020786 | 0.012597 | 0.005467 | -0.018264 | 0.010997 | -0.003401 | 0.010305 | 23.560 | No |
| rs77167103 | 2 | 216448804 | G/A | -0.131086 | 0.027923 | 0.106557 | 0.057379 | 0.148033 | 0.053994 | 0.011883 | 0.013732 | 0.035056 | 0.028464 | -0.059919 | 0.026763 | 22.039 | No |
| rs11914916 | 3 | 63230909 | A/C | -0.051829 | 0.010592 | 0.086625 | 0.021461 | 0.009611 | 0.019481 | -0.003520 | 0.005193 | 0.020558 | 0.010641 | -0.012529 | 0.009667 | 23.944 | No |
| rs115777037 | 3 | 119062265 | G/A | -0.181245 | 0.038794 | 0.231287 | 0.079005 | 0.121827 | 0.074458 | -0.001735 | 0.019053 | -0.008389 | 0.039178 | -0.005591 | 0.036926 | 21.827 | No |
| rs1233388 | 6 | 29553727 | G/A | -0.058264 | 0.012576 | 0.027292 | 0.025153 | 0.081196 | 0.023288 | 0.002753 | 0.006178 | -0.007682 | 0.012473 | 0.004697 | 0.011557 | 21.464 | No |
| rs11114033 | 12 | 109099784 | A/G | -0.052551 | 0.010913 | 0.066205 | 0.021784 | 0.026148 | 0.019813 | 0.007045 | 0.005349 | -0.009623 | 0.010795 | -0.010324 | 0.009831 | 23.189 | No |
| rs2092880 | 20 | 1381939 | G/T | 0.057124 | 0.012176 | -0.059385 | 0.024572 | -0.051213 | 0.022655 | 0.007710 | 0.005975 | 0.000033 | 0.012173 | -0.012312 | 0.011235 | 22.010 | No |

**Table S688:** Self-rated health $\rightarrow$ Ever used cannabis (7 SNPs, 0 at the stricter selection threshold)

| | | | | Exposure | | | | | | Outcome | | | | | | | |
|---|---|---|---|---|---|---|---|---|---|---|---|---|---|---|---|---|---|
| SNP | Chr | Position (bp) | EA/OA | $\hat{\gamma}_o$ | SE | $\hat{\gamma}_f$ | SE | $\hat{\gamma}_m$ | SE | $\hat{\beta}_o$ | SE | $\hat{\beta}_f$ | SE | $\hat{\beta}_m$ | SE | $F$ | Strict |
| rs6757022 | 2 | 68160635 | T/C | 0.053985 | 0.011122 | -0.043238 | 0.022185 | -0.066824 | 0.020786 | -0.000184 | 0.007687 | 0.001373 | 0.015783 | 0.000112 | 0.014838 | 23.560 | No |
| rs77167103 | 2 | 216448804 | G/A | -0.131086 | 0.027923 | 0.106557 | 0.057379 | 0.148033 | 0.053994 | -0.014248 | 0.019018 | 0.038296 | 0.037724 | -0.005028 | 0.036815 | 22.039 | No |
| rs11914916 | 3 | 63230909 | A/C | -0.051829 | 0.010592 | 0.086625 | 0.021461 | 0.009611 | 0.019481 | -0.002047 | 0.007241 | -0.002586 | 0.014820 | 0.002407 | 0.013585 | 23.944 | No |
| rs115777037 | 3 | 119062265 | G/A | -0.181245 | 0.038794 | 0.231287 | 0.079005 | 0.121827 | 0.074458 | 0.010451 | 0.027481 | -0.053736 | 0.056033 | 0.040657 | 0.051922 | 21.827 | No |
| rs1233388 | 6 | 29553727 | G/A | -0.058264 | 0.012576 | 0.027292 | 0.025153 | 0.081196 | 0.023288 | 0.002135 | 0.008523 | -0.010082 | 0.017285 | 0.006315 | 0.016163 | 21.464 | No |
| rs11114033 | 12 | 109099784 | A/G | -0.052551 | 0.010913 | 0.066205 | 0.021784 | 0.026148 | 0.019813 | -0.005721 | 0.007531 | -0.002705 | 0.014731 | 0.017818 | 0.013287 | 23.189 | No |
| rs2092880 | 20 | 1381939 | G/T | 0.057124 | 0.012176 | -0.059385 | 0.024572 | -0.051213 | 0.022655 | 0.011120 | 0.008452 | -0.001023 | 0.017039 | -0.024675 | 0.015840 | 22.010 | No |

**Table S689:** Self-rated health $\rightarrow$ $FEV_1$ (7 SNPs, 0 at the stricter selection threshold)

| | | | | Exposure | | | | | | Outcome | | | | | | | |
|---|---|---|---|---|---|---|---|---|---|---|---|---|---|---|---|---|---|
| SNP | Chr | Position (bp) | EA/OA | $\hat{\gamma}_o$ | SE | $\hat{\gamma}_f$ | SE | $\hat{\gamma}_m$ | SE | $\hat{\beta}_o$ | SE | $\hat{\beta}_f$ | SE | $\hat{\beta}_m$ | SE | $F$ | Strict |
| rs6757022 | 2 | 68160635 | T/C | 0.053985 | 0.011122 | -0.043238 | 0.022185 | -0.066824 | 0.020786 | 0.005632 | 0.010332 | -0.044380 | 0.020534 | 0.039719 | 0.019195 | 23.560 | No |
| rs77167103 | 2 | 216448804 | G/A | -0.131086 | 0.027923 | 0.106557 | 0.057379 | 0.148033 | 0.053994 | 0.045079 | 0.025962 | -0.133709 | 0.052883 | 0.060804 | 0.049780 | 22.039 | No |
| rs11914916 | 3 | 63230909 | A/C | -0.051829 | 0.010592 | 0.086625 | 0.021461 | 0.009611 | 0.019481 | 0.007890 | 0.009823 | 0.019317 | 0.019919 | -0.036899 | 0.018074 | 23.944 | No |
| rs115777037 | 3 | 119062265 | G/A | -0.181245 | 0.038794 | 0.231287 | 0.079005 | 0.121827 | 0.074458 | -0.063648 | 0.036053 | 0.135353 | 0.074090 | -0.030328 | 0.069796 | 21.827 | No |
| rs1233388 | 6 | 29553727 | G/A | -0.058264 | 0.012576 | 0.027292 | 0.025153 | 0.081196 | 0.023288 | 0.007691 | 0.011657 | -0.026584 | 0.023366 | 0.031434 | 0.021591 | 21.464 | No |
| rs11114033 | 12 | 109099784 | A/G | -0.052551 | 0.010913 | 0.066205 | 0.021784 | 0.026148 | 0.019813 | 0.006652 | 0.010105 | -0.047477 | 0.020183 | 0.034012 | 0.018357 | 23.189 | No |
| rs2092880 | 20 | 1381939 | G/T | 0.057124 | 0.012176 | -0.059385 | 0.024572 | -0.051213 | 0.022655 | -0.000480 | 0.011296 | -0.032711 | 0.022875 | 0.033419 | 0.021063 | 22.010 | No |

**Table S690:** Self-rated health $\rightarrow$ Hay fever (7 SNPs, 0 at the stricter selection threshold)

| | | | | Exposure | | | | | | Outcome | | | | | | | |
|---|---|---|---|---|---|---|---|---|---|---|---|---|---|---|---|---|---|
| SNP | Chr | Position (bp) | EA/OA | $\hat{\gamma}_o$ | SE | $\hat{\gamma}_f$ | SE | $\hat{\gamma}_m$ | SE | $\hat{\beta}_o$ | SE | $\hat{\beta}_f$ | SE | $\hat{\beta}_m$ | SE | $F$ | Strict |
| rs6757022 | 2 | 68160635 | T/C | 0.053985 | 0.011122 | -0.043238 | 0.022185 | -0.066824 | 0.020786 | -0.001121 | 0.004480 | 0.007534 | 0.009101 | -0.005749 | 0.008566 | 23.560 | No |
| rs77167103 | 2 | 216448804 | G/A | -0.131086 | 0.027923 | 0.106557 | 0.057379 | 0.148033 | 0.053994 | 0.005668 | 0.011304 | -0.001048 | 0.023659 | -0.011587 | 0.022412 | 22.039 | No |
| rs11914916 | 3 | 63230909 | A/C | -0.051829 | 0.010592 | 0.086625 | 0.021461 | 0.009611 | 0.019481 | -0.009712 | 0.004276 | 0.007000 | 0.008834 | 0.012233 | 0.008032 | 23.944 | No |
| rs115777037 | 3 | 119062265 | G/A | -0.181245 | 0.038794 | 0.231287 | 0.079005 | 0.121827 | 0.074458 | 0.000991 | 0.015542 | -0.038712 | 0.032452 | 0.037774 | 0.030616 | 21.827 | No |
| rs1233388 | 6 | 29553727 | G/A | -0.058264 | 0.012576 | 0.027292 | 0.025153 | 0.081196 | 0.023288 | -0.003217 | 0.005068 | -0.004537 | 0.010328 | 0.004128 | 0.009614 | 21.464 | No |
| rs11114033 | 12 | 109099784 | A/G | -0.052551 | 0.010913 | 0.066205 | 0.021784 | 0.026148 | 0.019813 | 0.001030 | 0.004390 | -0.014393 | 0.008994 | 0.011786 | 0.008203 | 23.189 | No |
| rs2092880 | 20 | 1381939 | G/T | 0.057124 | 0.012176 | -0.059385 | 0.024572 | -0.051213 | 0.022655 | 0.002493 | 0.004923 | -0.015008 | 0.010119 | 0.009813 | 0.009365 | 22.010 | No |

**Table S691:** Self-rated health → HDL cholesterol (7 SNPs, 0 at the stricter selection threshold)

| | | | | Exposure | | | | | | Outcome | | | | | | | |
|---|---|---|---|---|---|---|---|---|---|---|---|---|---|---|---|---|---|
| SNP | Chr | Position (bp) | EA/OA | $\hat{\gamma}_o$ | SE | $\hat{\gamma}_f$ | SE | $\hat{\gamma}_m$ | SE | $\hat{\beta}_o$ | SE | $\hat{\beta}_f$ | SE | $\hat{\beta}_m$ | SE | $F$ | Strict |
| rs6757022 | 2 | 68160635 | T/C | 0.053985 | 0.011122 | -0.043238 | 0.022185 | -0.066824 | 0.020786 | -0.005674 | 0.011678 | -0.003142 | 0.023462 | 0.003247 | 0.022092 | 23.560 | No |
| rs77167103 | 2 | 216448804 | G/A | -0.131086 | 0.027923 | 0.106557 | 0.057379 | 0.148033 | 0.053994 | 0.007450 | 0.029555 | -0.004724 | 0.061042 | -0.009348 | 0.057645 | 22.039 | No |
| rs11914916 | 3 | 63230909 | A/C | -0.051829 | 0.010592 | 0.086625 | 0.021461 | 0.009611 | 0.019481 | -0.004045 | 0.011064 | 0.003182 | 0.022591 | 0.003258 | 0.020549 | 23.944 | No |
| rs115777037 | 3 | 119062265 | G/A | -0.181245 | 0.038794 | 0.231287 | 0.079005 | 0.121827 | 0.074458 | -0.082267 | 0.040561 | 0.176723 | 0.084287 | -0.001693 | 0.078840 | 21.827 | No |
| rs1233388 | 6 | 29553727 | G/A | -0.058264 | 0.012576 | 0.027292 | 0.025153 | 0.081196 | 0.023288 | -0.023107 | 0.013200 | 0.050529 | 0.026506 | 0.006964 | 0.024544 | 21.464 | No |
| rs11114033 | 12 | 109099784 | A/G | -0.052551 | 0.010913 | 0.066205 | 0.021784 | 0.026148 | 0.019813 | -0.031897 | 0.011400 | 0.020506 | 0.022976 | 0.016566 | 0.021010 | 23.189 | No |
| rs2092880 | 20 | 1381939 | G/T | 0.057124 | 0.012176 | -0.059385 | 0.024572 | -0.051213 | 0.022655 | 0.003397 | 0.012741 | -0.009468 | 0.025811 | 0.016098 | 0.023777 | 22.010 | No |

**Table S692:** Self-rated health → Height (7 SNPs, 0 at the stricter selection threshold)

| | | | | Exposure | | | | | | Outcome | | | | | | | |
|---|---|---|---|---|---|---|---|---|---|---|---|---|---|---|---|---|---|
| SNP | Chr | Position (bp) | EA/OA | $\hat{\gamma}_o$ | SE | $\hat{\gamma}_f$ | SE | $\hat{\gamma}_m$ | SE | $\hat{\beta}_o$ | SE | $\hat{\beta}_f$ | SE | $\hat{\beta}_m$ | SE | $F$ | Strict |
| rs6757022 | 2 | 68160635 | T/C | 0.053985 | 0.011122 | -0.043238 | 0.022185 | -0.066824 | 0.020786 | 0.013190 | 0.009264 | 0.000622 | 0.018113 | -0.034164 | 0.017055 | 23.560 | No |
| rs77167103 | 2 | 216448804 | G/A | -0.131086 | 0.027923 | 0.106557 | 0.057379 | 0.148033 | 0.053994 | -0.030495 | 0.023169 | 0.026281 | 0.046665 | 0.022444 | 0.044308 | 22.039 | No |
| rs11914916 | 3 | 63230909 | A/C | -0.051829 | 0.010592 | 0.086625 | 0.021461 | 0.009611 | 0.019481 | -0.004623 | 0.008610 | -0.006634 | 0.017391 | 0.013463 | 0.015906 | 23.944 | No |
| rs115777037 | 3 | 119062265 | G/A | -0.181245 | 0.038794 | 0.231287 | 0.079005 | 0.121827 | 0.074458 | 0.047855 | 0.032284 | -0.018616 | 0.064591 | -0.070282 | 0.061322 | 21.827 | No |
| rs1233388 | 6 | 29553727 | G/A | -0.058264 | 0.012576 | 0.027292 | 0.025153 | 0.081196 | 0.023288 | -0.015386 | 0.010436 | 0.010356 | 0.020525 | -0.018526 | 0.019104 | 21.464 | No |
| rs11114033 | 12 | 109099784 | A/G | -0.052551 | 0.010913 | 0.066205 | 0.021784 | 0.026148 | 0.019813 | -0.002655 | 0.008898 | 0.008744 | 0.017644 | -0.002869 | 0.016149 | 23.189 | No |
| rs2092880 | 20 | 1381939 | G/T | 0.057124 | 0.012176 | -0.059385 | 0.024572 | -0.051213 | 0.022655 | -0.013467 | 0.009964 | 0.002747 | 0.019923 | 0.017088 | 0.018515 | 22.010 | No |

**Table S693:** Self-rated health → Hourly income (7 SNPs, 0 at the stricter selection threshold)

| | | | | Exposure | | | | | | Outcome | | | | | | | |
|---|---|---|---|---|---|---|---|---|---|---|---|---|---|---|---|---|---|
| SNP | Chr | Position (bp) | EA/OA | $\hat{\gamma}_o$ | SE | $\hat{\gamma}_f$ | SE | $\hat{\gamma}_m$ | SE | $\hat{\beta}_o$ | SE | $\hat{\beta}_f$ | SE | $\hat{\beta}_m$ | SE | $F$ | Strict |
| rs6757022 | 2 | 68160635 | T/C | 0.053985 | 0.011122 | -0.043238 | 0.022185 | -0.066824 | 0.020786 | 0.011332 | 0.013390 | -0.008991 | 0.024590 | -0.013813 | 0.022783 | 23.560 | No |
| rs77167103 | 2 | 216448804 | G/A | -0.131086 | 0.027923 | 0.106557 | 0.057379 | 0.148033 | 0.053994 | 0.006155 | 0.033511 | 0.009628 | 0.062972 | -0.008463 | 0.058516 | 22.039 | No |
| rs11914916 | 3 | 63230909 | A/C | -0.051829 | 0.010592 | 0.086625 | 0.021461 | 0.009611 | 0.019481 | 0.012469 | 0.012728 | -0.010418 | 0.023936 | -0.014862 | 0.021355 | 23.944 | No |
| rs115777037 | 3 | 119062265 | G/A | -0.181245 | 0.038794 | 0.231287 | 0.079005 | 0.121827 | 0.074458 | 0.103829 | 0.047357 | -0.097971 | 0.087628 | -0.076465 | 0.082431 | 21.827 | No |
| rs1233388 | 6 | 29553727 | G/A | -0.058264 | 0.012576 | 0.027292 | 0.025153 | 0.081196 | 0.023288 | 0.003044 | 0.015216 | 0.009937 | 0.027986 | -0.023280 | 0.025443 | 21.464 | No |
| rs11114033 | 12 | 109099784 | A/G | -0.052551 | 0.010913 | 0.066205 | 0.021784 | 0.026148 | 0.019813 | -0.026554 | 0.013134 | 0.044770 | 0.024336 | 0.018515 | 0.021746 | 23.189 | No |
| rs2092880 | 20 | 1381939 | G/T | 0.057124 | 0.012176 | -0.059385 | 0.024572 | -0.051213 | 0.022655 | 0.008195 | 0.014650 | -0.009500 | 0.027107 | -0.006226 | 0.024662 | 22.010 | No |

**Table S694:** Self-rated health → Household income (7 SNPs, 0 at the stricter selection threshold)

| | | | | Exposure | | | | | | Outcome | | | | | | | |
|---|---|---|---|---|---|---|---|---|---|---|---|---|---|---|---|---|---|
| SNP | Chr | Position (bp) | EA/OA | $\hat{\gamma}_o$ | SE | $\hat{\gamma}_f$ | SE | $\hat{\gamma}_m$ | SE | $\hat{\beta}_o$ | SE | $\hat{\beta}_f$ | SE | $\hat{\beta}_m$ | SE | $F$ | Strict |
| rs6757022 | 2 | 68160635 | T/C | 0.053985 | 0.011122 | -0.043238 | 0.022185 | -0.066824 | 0.020786 | -0.009653 | 0.010887 | -0.004024 | 0.021516 | 0.020761 | 0.020145 | 23.560 | No |
| rs77167103 | 2 | 216448804 | G/A | -0.131086 | 0.027923 | 0.106557 | 0.057379 | 0.148033 | 0.053994 | -0.018897 | 0.027317 | -0.014400 | 0.055375 | 0.054435 | 0.051918 | 22.039 | No |
| rs11914916 | 3 | 63230909 | A/C | -0.051829 | 0.010592 | 0.086625 | 0.021461 | 0.009611 | 0.019481 | -0.007689 | 0.010380 | -0.010654 | 0.020710 | 0.019412 | 0.018703 | 23.944 | No |
| rs115777037 | 3 | 119062265 | G/A | -0.181245 | 0.038794 | 0.231287 | 0.079005 | 0.121827 | 0.074458 | -0.020341 | 0.038384 | 0.075827 | 0.076296 | -0.022275 | 0.071972 | 21.827 | No |
| rs1233388 | 6 | 29553727 | G/A | -0.058264 | 0.012576 | 0.027292 | 0.025153 | 0.081196 | 0.023288 | -0.007033 | 0.012349 | -0.003618 | 0.024468 | 0.001071 | 0.022524 | 21.464 | No |
| rs11114033 | 12 | 109099784 | A/G | -0.052551 | 0.010913 | 0.066205 | 0.021784 | 0.026148 | 0.019813 | -0.027252 | 0.010667 | 0.020983 | 0.021006 | 0.034844 | 0.019068 | 23.189 | No |
| rs2092880 | 20 | 1381939 | G/T | 0.057124 | 0.012176 | -0.059385 | 0.024572 | -0.051213 | 0.022655 | 0.023008 | 0.011909 | -0.024724 | 0.023719 | -0.020483 | 0.021823 | 22.010 | No |

**Table S695:** Self-rated health → Migraine (7 SNPs, 0 at the stricter selection threshold)

| | | | | Exposure | | | | | | Outcome | | | | | | | |
|---|---|---|---|---|---|---|---|---|---|---|---|---|---|---|---|---|---|
| SNP | Chr | Position (bp) | EA/OA | $\hat{\gamma}_o$ | SE | $\hat{\gamma}_f$ | SE | $\hat{\gamma}_m$ | SE | $\hat{\beta}_o$ | SE | $\hat{\beta}_f$ | SE | $\hat{\beta}_m$ | SE | $F$ | Strict |
| rs6757022 | 2 | 68160635 | T/C | 0.053985 | 0.011122 | -0.043238 | 0.022185 | -0.066824 | 0.020786 | 0.000523 | 0.003551 | 0.008070 | 0.007079 | -0.005149 | 0.006642 | 23.560 | No |
| rs77167103 | 2 | 216448804 | G/A | -0.131086 | 0.027923 | 0.106557 | 0.057379 | 0.148033 | 0.053994 | 0.004993 | 0.008877 | -0.004441 | 0.018297 | -0.005916 | 0.017193 | 22.039 | No |
| rs11914916 | 3 | 63230909 | A/C | -0.051829 | 0.010592 | 0.086625 | 0.021461 | 0.009611 | 0.019481 | 0.001256 | 0.003398 | -0.002713 | 0.006861 | 0.004073 | 0.006229 | 23.944 | No |
| rs115777037 | 3 | 119062265 | G/A | -0.181245 | 0.038794 | 0.231287 | 0.079005 | 0.121827 | 0.074458 | 0.012077 | 0.012382 | 0.017816 | 0.025066 | -0.047071 | 0.023495 | 21.827 | No |
| rs1233388 | 6 | 29553727 | G/A | -0.058264 | 0.012576 | 0.027292 | 0.025153 | 0.081196 | 0.023288 | 0.003409 | 0.004021 | 0.003385 | 0.008037 | -0.007308 | 0.007433 | 21.464 | No |
| rs11114033 | 12 | 109099784 | A/G | -0.052551 | 0.010913 | 0.066205 | 0.021784 | 0.026148 | 0.019813 | -0.004234 | 0.003503 | 0.009659 | 0.006999 | 0.001204 | 0.006367 | 23.189 | No |
| rs2092880 | 20 | 1381939 | G/T | 0.057124 | 0.012176 | -0.059385 | 0.024572 | -0.051213 | 0.022655 | -0.004519 | 0.003907 | 0.007619 | 0.007873 | 0.003313 | 0.007249 | 22.010 | No |

**Table S696:** Self-rated health → Morningness (7 SNPs, 0 at the stricter selection threshold)

| | | | | Exposure | | | | | | Outcome | | | | | | | |
|---|---|---|---|---|---|---|---|---|---|---|---|---|---|---|---|---|---|
| SNP | Chr | Position (bp) | EA/OA | $\hat{\gamma}_o$ | SE | $\hat{\gamma}_f$ | SE | $\hat{\gamma}_m$ | SE | $\hat{\beta}_o$ | SE | $\hat{\beta}_f$ | SE | $\hat{\beta}_m$ | SE | $F$ | Strict |
| rs6757022 | 2 | 68160635 | T/C | 0.053985 | 0.011122 | -0.043238 | 0.022185 | -0.066824 | 0.020786 | 0.002485 | 0.011179 | -0.004865 | 0.022313 | -0.000300 | 0.020890 | 23.560 | No |
| rs77167103 | 2 | 216448804 | G/A | -0.131086 | 0.027923 | 0.106557 | 0.057379 | 0.148033 | 0.053994 | 0.004883 | 0.028063 | 0.035119 | 0.057692 | -0.037384 | 0.054195 | 22.039 | No |
| rs11914916 | 3 | 63230909 | A/C | -0.051829 | 0.010592 | 0.086625 | 0.021461 | 0.009611 | 0.019481 | -0.007408 | 0.010672 | 0.013210 | 0.021617 | -0.001755 | 0.019617 | 23.944 | No |
| rs115777037 | 3 | 119062265 | G/A | -0.181245 | 0.038794 | 0.231287 | 0.079005 | 0.121827 | 0.074458 | -0.032205 | 0.039009 | -0.004784 | 0.079535 | 0.072989 | 0.074953 | 21.827 | No |
| rs1233388 | 6 | 29553727 | G/A | -0.058264 | 0.012576 | 0.027292 | 0.025153 | 0.081196 | 0.023288 | -0.009500 | 0.012647 | -0.005052 | 0.025314 | 0.020576 | 0.023424 | 21.464 | No |
| rs11114033 | 12 | 109099784 | A/G | -0.052551 | 0.010913 | 0.066205 | 0.021784 | 0.026148 | 0.019813 | -0.032250 | 0.010984 | 0.025975 | 0.021925 | 0.026345 | 0.019927 | 23.189 | No |
| rs2092880 | 20 | 1381939 | G/T | 0.057124 | 0.012176 | -0.059385 | 0.024572 | -0.051213 | 0.022655 | 0.003141 | 0.012252 | -0.035878 | 0.024731 | 0.025454 | 0.022793 | 22.010 | No |

**Table S697:** Self-rated health → Myopia (7 SNPs, 0 at the stricter selection threshold)

| | | | | Exposure | | | | | | Outcome | | | | | | | |
|---|---|---|---|---|---|---|---|---|---|---|---|---|---|---|---|---|---|
| SNP | Chr | Position (bp) | EA/OA | $\hat{\gamma}_o$ | SE | $\hat{\gamma}_f$ | SE | $\hat{\gamma}_m$ | SE | $\hat{\beta}_o$ | SE | $\hat{\beta}_f$ | SE | $\hat{\beta}_m$ | SE | $F$ | Strict |
| rs6757022 | 2 | 68160635 | T/C | 0.053985 | 0.011122 | -0.043238 | 0.022185 | -0.066824 | 0.020786 | -0.007497 | 0.008187 | -0.005120 | 0.014460 | 0.024604 | 0.013436 | 23.560 | No |
| rs77167103 | 2 | 216448804 | G/A | -0.131086 | 0.027923 | 0.106557 | 0.057379 | 0.148033 | 0.053994 | -0.008493 | 0.021275 | -0.028958 | 0.037740 | 0.039934 | 0.035635 | 22.039 | No |
| rs11914916 | 3 | 63230909 | A/C | -0.051829 | 0.010592 | 0.086625 | 0.021461 | 0.009611 | 0.019481 | 0.003395 | 0.007841 | -0.001833 | 0.013991 | -0.003761 | 0.012447 | 23.944 | No |
| rs115777037 | 3 | 119062265 | G/A | -0.181245 | 0.038794 | 0.231287 | 0.079005 | 0.121827 | 0.074458 | 0.014281 | 0.028786 | -0.006286 | 0.051292 | -0.007799 | 0.048082 | 21.827 | No |
| rs1233388 | 6 | 29553727 | G/A | -0.058264 | 0.012576 | 0.027292 | 0.025153 | 0.081196 | 0.023288 | 0.008355 | 0.009452 | 0.003292 | 0.016490 | -0.019310 | 0.015087 | 21.464 | No |
| rs11114033 | 12 | 109099784 | A/G | -0.052551 | 0.010913 | 0.066205 | 0.021784 | 0.026148 | 0.019813 | -0.013277 | 0.008202 | 0.016583 | 0.014430 | 0.006639 | 0.012841 | 23.189 | No |
| rs2092880 | 20 | 1381939 | G/T | 0.057124 | 0.012176 | -0.059385 | 0.024572 | -0.051213 | 0.022655 | -0.006493 | 0.009137 | 0.004659 | 0.016066 | 0.007798 | 0.014497 | 22.010 | No |

**Table S698:** Self-rated health → Neuroticism (7 SNPs, 0 at the stricter selection threshold)

| | | | | Exposure | | | | | | Outcome | | | | | | | |
|---|---|---|---|---|---|---|---|---|---|---|---|---|---|---|---|---|---|
| SNP | Chr | Position (bp) | EA/OA | $\hat{\gamma}_o$ | SE | $\hat{\gamma}_f$ | SE | $\hat{\gamma}_m$ | SE | $\hat{\beta}_o$ | SE | $\hat{\beta}_f$ | SE | $\hat{\beta}_m$ | SE | $F$ | Strict |
| rs6757022 | 2 | 68160635 | T/C | 0.053985 | 0.011122 | -0.043238 | 0.022185 | -0.066824 | 0.020786 | -0.015598 | 0.012335 | 0.046269 | 0.024268 | -0.015571 | 0.022804 | 23.560 | No |
| rs77167103 | 2 | 216448804 | G/A | -0.131086 | 0.027923 | 0.106557 | 0.057379 | 0.148033 | 0.053994 | 0.064527 | 0.030729 | -0.109008 | 0.062581 | -0.029256 | 0.058809 | 22.039 | No |
| rs11914916 | 3 | 63230909 | A/C | -0.051829 | 0.010592 | 0.086625 | 0.021461 | 0.009611 | 0.019481 | 0.024234 | 0.011770 | -0.046232 | 0.023719 | 0.002550 | 0.021453 | 23.944 | No |
| rs115777037 | 3 | 119062265 | G/A | -0.181245 | 0.038794 | 0.231287 | 0.079005 | 0.121827 | 0.074458 | 0.014403 | 0.042463 | -0.062615 | 0.085343 | 0.018097 | 0.079278 | 21.827 | No |
| rs1233388 | 6 | 29553727 | G/A | -0.058264 | 0.012576 | 0.027292 | 0.025153 | 0.081196 | 0.023288 | 0.023284 | 0.013937 | 0.041650 | 0.027781 | -0.061391 | 0.025621 | 21.464 | No |
| rs11114033 | 12 | 109099784 | A/G | -0.052551 | 0.010913 | 0.066205 | 0.021784 | 0.026148 | 0.019813 | 0.033815 | 0.012087 | -0.050337 | 0.023797 | -0.019609 | 0.021581 | 23.189 | No |
| rs2092880 | 20 | 1381939 | G/T | 0.057124 | 0.012176 | -0.059385 | 0.024572 | -0.051213 | 0.022655 | -0.025084 | 0.013540 | 0.020181 | 0.027159 | 0.030280 | 0.024959 | 22.010 | No |

**Table S699:** Self-rated health → Non-HDL cholesterol (7 SNPs, 0 at the stricter selection threshold)

| | | | | Exposure | | | | | | Outcome | | | | | | | |
|---|---|---|---|---|---|---|---|---|---|---|---|---|---|---|---|---|---|
| SNP | Chr | Position (bp) | EA/OA | $\hat{\gamma}_o$ | SE | $\hat{\gamma}_f$ | SE | $\hat{\gamma}_m$ | SE | $\hat{\beta}_o$ | SE | $\hat{\beta}_f$ | SE | $\hat{\beta}_m$ | SE | $F$ | Strict |
| rs6757022 | 2 | 68160635 | T/C | 0.053985 | 0.011122 | -0.043238 | 0.022185 | -0.066824 | 0.020786 | -0.010134 | 0.011309 | 0.000356 | 0.022675 | 0.019058 | 0.021294 | 23.560 | No |
| rs77167103 | 2 | 216448804 | G/A | -0.131086 | 0.027923 | 0.106557 | 0.057379 | 0.148033 | 0.053994 | -0.012117 | 0.028542 | 0.010498 | 0.058790 | 0.023195 | 0.055421 | 22.039 | No |
| rs11914916 | 3 | 63230909 | A/C | -0.051829 | 0.010592 | 0.086625 | 0.021461 | 0.009611 | 0.019481 | 0.003057 | 0.010727 | -0.014042 | 0.021899 | 0.008303 | 0.019910 | 23.944 | No |
| rs115777037 | 3 | 119062265 | G/A | -0.181245 | 0.038794 | 0.231287 | 0.079005 | 0.121827 | 0.074458 | 0.028927 | 0.039222 | -0.007755 | 0.080957 | -0.042913 | 0.076266 | 21.827 | No |
| rs1233388 | 6 | 29553727 | G/A | -0.058264 | 0.012576 | 0.027292 | 0.025153 | 0.081196 | 0.023288 | 0.002991 | 0.012800 | 0.018488 | 0.025690 | 0.001024 | 0.023792 | 21.464 | No |
| rs11114033 | 12 | 109099784 | A/G | -0.052551 | 0.010913 | 0.066205 | 0.021784 | 0.026148 | 0.019813 | 0.018543 | 0.011036 | -0.022197 | 0.022248 | 0.005482 | 0.020295 | 23.189 | No |
| rs2092880 | 20 | 1381939 | G/T | 0.057124 | 0.012176 | -0.059385 | 0.024572 | -0.051213 | 0.022655 | -0.013710 | 0.012347 | 0.026916 | 0.025063 | -0.002031 | 0.023124 | 22.010 | No |

**Table S700:** Self-rated health → Number of children (7 SNPs, 0 at the stricter selection threshold)

| | | | | Exposure | | | | | | Outcome | | | | | | | |
|---|---|---|---|---|---|---|---|---|---|---|---|---|---|---|---|---|---|
| SNP | Chr | Position (bp) | EA/OA | $\hat{\gamma}_o$ | SE | $\hat{\gamma}_f$ | SE | $\hat{\gamma}_m$ | SE | $\hat{\beta}_o$ | SE | $\hat{\beta}_f$ | SE | $\hat{\beta}_m$ | SE | $F$ | Strict |
| rs6757022 | 2 | 68160635 | T/C | 0.053985 | 0.011122 | -0.043238 | 0.022185 | -0.066824 | 0.020786 | -0.009995 | 0.011064 | 0.010249 | 0.022103 | 0.019584 | 0.020700 | 23.560 | No |
| rs77167103 | 2 | 216448804 | G/A | -0.131086 | 0.027923 | 0.106557 | 0.057379 | 0.148033 | 0.053994 | 0.039745 | 0.027769 | -0.077229 | 0.057159 | -0.007609 | 0.053753 | 22.039 | No |
| rs11914916 | 3 | 63230909 | A/C | -0.051829 | 0.010592 | 0.086625 | 0.021461 | 0.009611 | 0.019481 | -0.012436 | 0.010563 | 0.019666 | 0.021413 | -0.000484 | 0.019433 | 23.944 | No |
| rs115777037 | 3 | 119062265 | G/A | -0.181245 | 0.038794 | 0.231287 | 0.079005 | 0.121827 | 0.074458 | -0.017987 | 0.038589 | 0.023021 | 0.078766 | 0.015172 | 0.074227 | 21.827 | No |
| rs1233388 | 6 | 29553727 | G/A | -0.058264 | 0.012576 | 0.027292 | 0.025153 | 0.081196 | 0.023288 | 0.019671 | 0.012521 | 0.023589 | 0.025077 | -0.059670 | 0.023212 | 21.464 | No |
| rs11114033 | 12 | 109099784 | A/G | -0.052551 | 0.010913 | 0.066205 | 0.021784 | 0.026148 | 0.019813 | -0.009096 | 0.010873 | -0.017601 | 0.021725 | 0.024655 | 0.019753 | 23.189 | No |
| rs2092880 | 20 | 1381939 | G/T | 0.057124 | 0.012176 | -0.059385 | 0.024572 | -0.051213 | 0.022655 | 0.004136 | 0.012125 | -0.041969 | 0.024506 | 0.032553 | 0.022593 | 22.010 | No |

**Table S701:** Self-rated health → Subjective well-being (7 SNPs, 0 at the stricter selection threshold)

| | | | | Exposure | | | | | | Outcome | | | | | | | |
|---|---|---|---|---|---|---|---|---|---|---|---|---|---|---|---|---|---|
| SNP | Chr | Position (bp) | EA/OA | $\hat{\gamma}_o$ | SE | $\hat{\gamma}_f$ | SE | $\hat{\gamma}_m$ | SE | $\hat{\beta}_o$ | SE | $\hat{\beta}_f$ | SE | $\hat{\beta}_m$ | SE | $F$ | Strict |
| rs6757022 | 2 | 68160635 | T/C | 0.053985 | 0.011122 | -0.043238 | 0.022185 | -0.066824 | 0.020786 | -0.009426 | 0.017704 | 0.042205 | 0.035299 | -0.016495 | 0.033368 | 23.560 | No |
| rs77167103 | 2 | 216448804 | G/A | -0.131086 | 0.027923 | 0.106557 | 0.057379 | 0.148033 | 0.053994 | -0.073261 | 0.045559 | 0.051663 | 0.093675 | 0.054289 | 0.088276 | 22.039 | No |
| rs11914916 | 3 | 63230909 | A/C | -0.051829 | 0.010592 | 0.086625 | 0.021461 | 0.009611 | 0.019481 | -0.040957 | 0.016963 | 0.100267 | 0.033713 | -0.026269 | 0.030780 | 23.944 | No |
| rs115777037 | 3 | 119062265 | G/A | -0.181245 | 0.038794 | 0.231287 | 0.079005 | 0.121827 | 0.074458 | 0.023484 | 0.060875 | -0.171143 | 0.122551 | 0.156159 | 0.117391 | 21.827 | No |
| rs1233388 | 6 | 29553727 | G/A | -0.058264 | 0.012576 | 0.027292 | 0.025153 | 0.081196 | 0.023288 | -0.042264 | 0.020414 | -0.003736 | 0.040003 | 0.076632 | 0.037382 | 21.464 | No |
| rs11114033 | 12 | 109099784 | A/G | -0.052551 | 0.010913 | 0.066205 | 0.021784 | 0.026148 | 0.019813 | -0.004082 | 0.017636 | 0.007731 | 0.033894 | -0.005496 | 0.031096 | 23.189 | No |
| rs2092880 | 20 | 1381939 | G/T | 0.057124 | 0.012176 | -0.059385 | 0.024572 | -0.051213 | 0.022655 | 0.018570 | 0.019766 | -0.037348 | 0.038726 | -0.005721 | 0.035432 | 22.010 | No |

**Table S702:** Self-rated health → Systolic blood pressure (7 SNPs, 0 at the stricter selection threshold)

| | | | | Exposure | | | | | | Outcome | | | | | | | |
|---|---|---|---|---|---|---|---|---|---|---|---|---|---|---|---|---|---|
| SNP | Chr | Position (bp) | EA/OA | $\hat{\gamma}_o$ | SE | $\hat{\gamma}_f$ | SE | $\hat{\gamma}_m$ | SE | $\hat{\beta}_o$ | SE | $\hat{\beta}_f$ | SE | $\hat{\beta}_m$ | SE | $F$ | Strict |
| rs6757022 | 2 | 68160635 | T/C | 0.053985 | 0.011122 | -0.043238 | 0.022185 | -0.066824 | 0.020786 | -0.005153 | 0.011115 | 0.013825 | 0.022312 | -0.014742 | 0.020939 | 23.560 | No |
| rs77167103 | 2 | 216448804 | G/A | -0.131086 | 0.027923 | 0.106557 | 0.057379 | 0.148033 | 0.053994 | -0.052733 | 0.027908 | 0.058149 | 0.057724 | 0.018922 | 0.054326 | 22.039 | No |
| rs11914916 | 3 | 63230909 | A/C | -0.051829 | 0.010592 | 0.086625 | 0.021461 | 0.009611 | 0.019481 | -0.001491 | 0.010551 | 0.019933 | 0.021563 | -0.011339 | 0.019604 | 23.944 | No |
| rs115777037 | 3 | 119062265 | G/A | -0.181245 | 0.038794 | 0.231287 | 0.079005 | 0.121827 | 0.074458 | -0.021780 | 0.038729 | 0.070658 | 0.079434 | -0.017811 | 0.074794 | 21.827 | No |
| rs1233388 | 6 | 29553727 | G/A | -0.058264 | 0.012576 | 0.027292 | 0.025153 | 0.081196 | 0.023288 | -0.004938 | 0.012594 | -0.014004 | 0.025292 | 0.009395 | 0.023439 | 21.464 | No |
| rs11114033 | 12 | 109099784 | A/G | -0.052551 | 0.010913 | 0.066205 | 0.021784 | 0.026148 | 0.019813 | 0.007854 | 0.010860 | -0.025528 | 0.021881 | 0.006644 | 0.019951 | 23.189 | No |
| rs2092880 | 20 | 1381939 | G/T | 0.057124 | 0.012176 | -0.059385 | 0.024572 | -0.051213 | 0.022655 | -0.006488 | 0.012141 | 0.011203 | 0.024642 | 0.003176 | 0.022731 | 22.010 | No |

### Subjective well-being

**Table S703:** Subjective well-being → Age at first birth (8 SNPs, 1 at the stricter selection threshold)

| | | | | Exposure | | | | | | Outcome | | | | | | | |
|---|---|---|---|---|---|---|---|---|---|---|---|---|---|---|---|---|---|
| SNP | Chr | Position (bp) | EA/OA | $\hat{\gamma}_o$ | SE | $\hat{\gamma}_f$ | SE | $\hat{\gamma}_m$ | SE | $\hat{\beta}_o$ | SE | $\hat{\beta}_f$ | SE | $\hat{\beta}_m$ | SE | $F$ | Strict |
| rs13254138 | 8 | 27286379 | A/G | -0.079147 | 0.017234 | 0.094250 | 0.033099 | 0.058507 | 0.030921 | 0.044835 | 0.016520 | -0.015153 | 0.033686 | -0.068920 | 0.030898 | 21.091 | No |
| rs35181671 | 8 | 129696384 | T/G | 0.090664 | 0.018559 | -0.113006 | 0.037173 | -0.050246 | 0.034100 | -0.004099 | 0.017536 | 0.017680 | 0.036959 | -0.004103 | 0.033964 | 23.865 | No |
| rs61829878 | 10 | 4484154 | T/C | 0.123437 | 0.026282 | -0.174858 | 0.051788 | -0.070743 | 0.048203 | 0.063235 | 0.024923 | -0.102111 | 0.051801 | -0.005694 | 0.048755 | 22.058 | No |
| rs10769716 | 11 | 6738952 | T/G | 0.098798 | 0.017847 | -0.123326 | 0.035188 | -0.072131 | 0.033274 | -0.037228 | 0.017159 | 0.080381 | 0.035640 | -0.009522 | 0.033347 | 30.645 | Yes |
| rs948847 | 11 | 57004344 | T/G | -0.077148 | 0.016121 | 0.070338 | 0.031788 | 0.066769 | 0.030070 | -0.005297 | 0.015401 | 0.029754 | 0.032146 | -0.037141 | 0.030125 | 22.902 | No |
| rs1784309 | 11 | 126823276 | C/T | -0.146150 | 0.027712 | 0.155406 | 0.054954 | 0.129177 | 0.050470 | -0.000148 | 0.026249 | -0.025766 | 0.054098 | 0.018459 | 0.048603 | 27.814 | No |
| rs73180684 | 13 | 38067994 | C/G | -0.334836 | 0.072936 | 0.427081 | 0.143411 | 0.246604 | 0.138204 | -0.023539 | 0.066653 | 0.233397 | 0.141932 | -0.170257 | 0.126809 | 21.076 | No |
| rs35734379 | 18 | 51337176 | A/G | 0.088915 | 0.018927 | -0.082330 | 0.038156 | -0.082918 | 0.035790 | 0.010124 | 0.018220 | 0.060086 | 0.038151 | -0.072455 | 0.035571 | 22.069 | No |

**Table S704:** Subjective well-being → Age at menarche (8 SNPs, 1 at the stricter selection threshold)

| | | | | Exposure | | | | | | Outcome | | | | | | | |
|---|---|---|---|---|---|---|---|---|---|---|---|---|---|---|---|---|---|
| SNP | Chr | Position (bp) | EA/OA | $\hat{\gamma}_o$ | SE | $\hat{\gamma}_f$ | SE | $\hat{\gamma}_m$ | SE | $\hat{\beta}_o$ | SE | $\hat{\beta}_f$ | SE | $\hat{\beta}_m$ | SE | $F$ | Strict |
| rs13254138 | 8 | 27286379 | A/G | -0.079147 | 0.017234 | 0.094250 | 0.033099 | 0.058507 | 0.030921 | 0.001467 | 0.014098 | 0.009161 | 0.027162 | -0.002731 | 0.024731 | 21.091 | No |
| rs35181671 | 8 | 129696384 | T/G | 0.090664 | 0.018559 | -0.113006 | 0.037173 | -0.050246 | 0.034100 | 0.033984 | 0.015082 | -0.048677 | 0.030352 | -0.013472 | 0.027534 | 23.865 | No |
| rs61829878 | 10 | 4484154 | T/C | 0.123437 | 0.026282 | -0.174858 | 0.051788 | -0.070743 | 0.048203 | 0.028538 | 0.021444 | -0.035546 | 0.041658 | -0.020909 | 0.038964 | 22.058 | No |
| rs10769716 | 11 | 6738952 | T/G | 0.098798 | 0.017847 | -0.123326 | 0.035188 | -0.072131 | 0.033274 | -0.013175 | 0.014645 | 0.004917 | 0.028669 | 0.028678 | 0.026735 | 30.645 | Yes |
| rs948847 | 11 | 57004344 | T/G | -0.077148 | 0.016121 | 0.070338 | 0.031788 | 0.066769 | 0.030070 | -0.008139 | 0.013223 | -0.001261 | 0.026331 | 0.022878 | 0.024588 | 22.902 | No |
| rs1784309 | 11 | 126823276 | C/T | -0.146150 | 0.027712 | 0.155406 | 0.054954 | 0.129177 | 0.050470 | -0.017369 | 0.022528 | 0.002484 | 0.044587 | 0.034563 | 0.040385 | 27.814 | No |
| rs73180684 | 13 | 38067994 | C/G | -0.334836 | 0.072936 | 0.427081 | 0.143411 | 0.246604 | 0.138204 | -0.049047 | 0.056546 | 0.098984 | 0.112935 | -0.011132 | 0.104452 | 21.076 | No |
| rs35734379 | 18 | 51337176 | A/G | 0.088915 | 0.018927 | -0.082330 | 0.038156 | -0.082918 | 0.035790 | -0.016883 | 0.015592 | 0.032924 | 0.031316 | -0.007675 | 0.029021 | 22.069 | No |

**Table S705:** Subjective well-being → Asthma (8 SNPs, 1 at the stricter selection threshold)

| | | | | Exposure | | | | | | Outcome | | | | | | | |
|---|---|---|---|---|---|---|---|---|---|---|---|---|---|---|---|---|---|
| SNP | Chr | Position (bp) | EA/OA | $\hat{\gamma}_o$ | SE | $\hat{\gamma}_f$ | SE | $\hat{\gamma}_m$ | SE | $\hat{\beta}_o$ | SE | $\hat{\beta}_f$ | SE | $\hat{\beta}_m$ | SE | $F$ | Strict |
| rs13254138 | 8 | 27286379 | A/G | -0.079147 | 0.017234 | 0.094250 | 0.033099 | 0.058507 | 0.030921 | 0.001629 | 0.003995 | -0.013371 | 0.007783 | 0.010643 | 0.007125 | 21.091 | No |
| rs35181671 | 8 | 129696384 | T/G | 0.090664 | 0.018559 | -0.113006 | 0.037173 | -0.050246 | 0.034100 | -0.002662 | 0.004254 | 0.004397 | 0.008656 | 0.000275 | 0.007877 | 23.865 | No |
| rs61829878 | 10 | 4484154 | T/C | 0.123437 | 0.026282 | -0.174858 | 0.051788 | -0.070743 | 0.048203 | -0.008519 | 0.006025 | -0.002556 | 0.012019 | 0.019558 | 0.011310 | 22.058 | No |
| rs10769716 | 11 | 6738952 | T/G | 0.098798 | 0.017847 | -0.123326 | 0.035188 | -0.072131 | 0.033274 | -0.000419 | 0.004104 | -0.008521 | 0.008196 | 0.008676 | 0.007663 | 30.645 | Yes |
| rs948847 | 11 | 57004344 | T/G | -0.077148 | 0.016121 | 0.070338 | 0.031788 | 0.066769 | 0.030070 | 0.000879 | 0.003724 | -0.002446 | 0.007510 | 0.000142 | 0.007048 | 22.902 | No |
| rs1784309 | 11 | 126823276 | C/T | -0.146150 | 0.027712 | 0.155406 | 0.054954 | 0.129177 | 0.050470 | 0.001916 | 0.006357 | 0.007942 | 0.012692 | -0.004685 | 0.011646 | 27.814 | No |
| rs73180684 | 13 | 38067994 | C/G | -0.334836 | 0.072936 | 0.427081 | 0.143411 | 0.246604 | 0.138204 | 0.041972 | 0.015855 | -0.036418 | 0.031641 | -0.048955 | 0.029963 | 21.076 | No |
| rs35734379 | 18 | 51337176 | A/G | 0.088915 | 0.018927 | -0.082330 | 0.038156 | -0.082918 | 0.035790 | -0.001774 | 0.004399 | -0.007899 | 0.008902 | 0.015875 | 0.008273 | 22.069 | No |

**Table S706:** Subjective well-being → BMI (8 SNPs, 1 at the stricter selection threshold)

| | | | | Exposure | | | | | | Outcome | | | | | | | |
|---|---|---|---|---|---|---|---|---|---|---|---|---|---|---|---|---|---|
| SNP | Chr | Position (bp) | EA/OA | $\hat{\gamma}_o$ | SE | $\hat{\gamma}_f$ | SE | $\hat{\gamma}_m$ | SE | $\hat{\beta}_o$ | SE | $\hat{\beta}_f$ | SE | $\hat{\beta}_m$ | SE | $F$ | Strict |
| rs13254138 | 8 | 27286379 | A/G | -0.079147 | 0.017234 | 0.094250 | 0.033099 | 0.058507 | 0.030921 | -0.014107 | 0.010275 | 0.029085 | 0.020293 | -0.013609 | 0.018642 | 21.091 | No |
| rs35181671 | 8 | 129696384 | T/G | 0.090664 | 0.018559 | -0.113006 | 0.037173 | -0.050246 | 0.034100 | -0.016330 | 0.010956 | 0.003420 | 0.022580 | 0.016940 | 0.020617 | 23.865 | No |
| rs61829878 | 10 | 4484154 | T/C | 0.123437 | 0.026282 | -0.174858 | 0.051788 | -0.070743 | 0.048203 | 0.010144 | 0.015595 | -0.042555 | 0.031296 | 0.021073 | 0.029464 | 22.058 | No |
| rs10769716 | 11 | 6738952 | T/G | 0.098798 | 0.017847 | -0.123326 | 0.035188 | -0.072131 | 0.033274 | 0.001956 | 0.010658 | -0.008703 | 0.021434 | 0.006596 | 0.020066 | 30.645 | Yes |
| rs948847 | 11 | 57004344 | T/G | -0.077148 | 0.016121 | 0.070338 | 0.031788 | 0.066769 | 0.030070 | 0.011045 | 0.009678 | -0.001291 | 0.019628 | -0.008833 | 0.018452 | 22.902 | No |
| rs1784309 | 11 | 126823276 | C/T | -0.146150 | 0.027712 | 0.155406 | 0.054954 | 0.129177 | 0.050470 | -0.015472 | 0.016502 | 0.079805 | 0.033201 | -0.031667 | 0.030504 | 27.814 | No |
| rs73180684 | 13 | 38067994 | C/G | -0.334836 | 0.072936 | 0.427081 | 0.143411 | 0.246604 | 0.138204 | 0.059797 | 0.040990 | -0.098034 | 0.082498 | -0.022300 | 0.078267 | 21.076 | No |
| rs35734379 | 18 | 51337176 | A/G | 0.088915 | 0.018927 | -0.082330 | 0.038156 | -0.082918 | 0.035790 | -0.000569 | 0.011441 | -0.035865 | 0.023275 | 0.043130 | 0.021668 | 22.069 | No |

**Table S707:** Subjective well-being → Cigarettes per day (8 SNPs, 1 at the stricter selection threshold)

| | | | | Exposure | | | | | | Outcome | | | | | | | |
|---|---|---|---|---|---|---|---|---|---|---|---|---|---|---|---|---|---|
| SNP | Chr | Position (bp) | EA/OA | $\hat{\gamma}_o$ | SE | $\hat{\gamma}_f$ | SE | $\hat{\gamma}_m$ | SE | $\hat{\beta}_o$ | SE | $\hat{\beta}_f$ | SE | $\hat{\beta}_m$ | SE | $F$ | Strict |
| rs13254138 | 8 | 27286379 | A/G | -0.079147 | 0.017234 | 0.094250 | 0.033099 | 0.058507 | 0.030921 | 0.006805 | 0.019354 | -0.066467 | 0.039338 | 0.030016 | 0.036108 | 21.091 | No |
| rs35181671 | 8 | 129696384 | T/G | 0.090664 | 0.018559 | -0.113006 | 0.037173 | -0.050246 | 0.034100 | -0.003054 | 0.020504 | 0.018144 | 0.044276 | -0.024000 | 0.040208 | 23.865 | No |
| rs61829878 | 10 | 4484154 | T/C | 0.123437 | 0.026282 | -0.174858 | 0.051788 | -0.070743 | 0.048203 | 0.003582 | 0.028746 | -0.026516 | 0.063806 | 0.026879 | 0.058676 | 22.058 | No |
| rs10769716 | 11 | 6738952 | T/G | 0.098798 | 0.017847 | -0.123326 | 0.035188 | -0.072131 | 0.033274 | 0.011781 | 0.019918 | -0.069032 | 0.042206 | 0.030096 | 0.039252 | 30.645 | Yes |
| rs948847 | 11 | 57004344 | T/G | -0.077148 | 0.016121 | 0.070338 | 0.031788 | 0.066769 | 0.030070 | -0.001539 | 0.018086 | 0.007429 | 0.038284 | -0.007179 | 0.035909 | 22.902 | No |
| rs1784309 | 11 | 126823276 | C/T | -0.146150 | 0.027712 | 0.155406 | 0.054954 | 0.129177 | 0.050470 | -0.014946 | 0.030251 | 0.009270 | 0.064812 | 0.020675 | 0.060943 | 27.814 | No |
| rs73180684 | 13 | 38067994 | C/G | -0.334836 | 0.072936 | 0.427081 | 0.143411 | 0.246604 | 0.138204 | 0.064426 | 0.072138 | -0.013271 | 0.156414 | -0.094207 | 0.144511 | 21.076 | No |
| rs35734379 | 18 | 51337176 | A/G | 0.088915 | 0.018927 | -0.082330 | 0.038156 | -0.082918 | 0.035790 | -0.033051 | 0.021205 | 0.030756 | 0.045951 | 0.036405 | 0.042581 | 22.069 | No |

**Table S708:** Subjective well-being → Cognitive performance (8 SNPs, 1 at the stricter selection threshold)

| | | | | Exposure | | | | | | Outcome | | | | | | | |
|---|---|---|---|---|---|---|---|---|---|---|---|---|---|---|---|---|---|
| SNP | Chr | Position (bp) | EA/OA | $\hat{\gamma}_o$ | SE | $\hat{\gamma}_f$ | SE | $\hat{\gamma}_m$ | SE | $\hat{\beta}_o$ | SE | $\hat{\beta}_f$ | SE | $\hat{\beta}_m$ | SE | $F$ | Strict |
| rs13254138 | 8 | 27286379 | A/G | -0.079147 | 0.017234 | 0.094250 | 0.033099 | 0.058507 | 0.030921 | 0.020702 | 0.016608 | -0.039530 | 0.032126 | -0.000384 | 0.030026 | 21.091 | No |
| rs35181671 | 8 | 129696384 | T/G | 0.090664 | 0.018559 | -0.113006 | 0.037173 | -0.050246 | 0.034100 | 0.015944 | 0.017925 | 0.011738 | 0.036017 | -0.017821 | 0.033047 | 23.865 | No |
| rs61829878 | 10 | 4484154 | T/C | 0.123437 | 0.026282 | -0.174858 | 0.051788 | -0.070743 | 0.048203 | 0.018879 | 0.025459 | -0.041498 | 0.050120 | -0.004268 | 0.046673 | 22.058 | No |
| rs10769716 | 11 | 6738952 | T/G | 0.098798 | 0.017847 | -0.123326 | 0.035188 | -0.072131 | 0.033274 | -0.016073 | 0.017319 | 0.041005 | 0.034113 | 0.002474 | 0.032217 | 30.645 | Yes |
| rs948847 | 11 | 57004344 | T/G | -0.077148 | 0.016121 | 0.070338 | 0.031788 | 0.066769 | 0.030070 | 0.036219 | 0.015609 | -0.083675 | 0.030879 | 0.008932 | 0.029246 | 22.902 | No |
| rs1784309 | 11 | 126823276 | C/T | -0.146150 | 0.027712 | 0.155406 | 0.054954 | 0.129177 | 0.050470 | -0.000487 | 0.026851 | -0.001246 | 0.053254 | -0.008410 | 0.048976 | 27.814 | No |
| rs73180684 | 13 | 38067994 | C/G | -0.334836 | 0.072936 | 0.427081 | 0.143411 | 0.246604 | 0.138204 | 0.043509 | 0.069746 | -0.080742 | 0.138040 | -0.011478 | 0.133702 | 21.076 | No |
| rs35734379 | 18 | 51337176 | A/G | 0.088915 | 0.018927 | -0.082330 | 0.038156 | -0.082918 | 0.035790 | 0.045778 | 0.018371 | -0.044201 | 0.036894 | -0.044191 | 0.034635 | 22.069 | No |

**Table S709:** Subjective well-being → Depressive symptoms (8 SNPs, 1 at the stricter selection threshold)

| | | | | Exposure | | | | | | Outcome | | | | | | | |
|---|---|---|---|---|---|---|---|---|---|---|---|---|---|---|---|---|---|
| SNP | Chr | Position (bp) | EA/OA | $\hat{\gamma}_o$ | SE | $\hat{\gamma}_f$ | SE | $\hat{\gamma}_m$ | SE | $\hat{\beta}_o$ | SE | $\hat{\beta}_f$ | SE | $\hat{\beta}_m$ | SE | $F$ | Strict |
| rs13254138 | 8 | 27286379 | A/G | -0.079147 | 0.017234 | 0.094250 | 0.033099 | 0.058507 | 0.030921 | 0.026249 | 0.011105 | -0.022064 | 0.021672 | -0.037307 | 0.019832 | 21.091 | No |
| rs35181671 | 8 | 129696384 | T/G | 0.090664 | 0.018559 | -0.113006 | 0.037173 | -0.050246 | 0.034100 | -0.015651 | 0.011831 | 0.023481 | 0.024098 | 0.007933 | 0.021931 | 23.865 | No |
| rs61829878 | 10 | 4484154 | T/C | 0.123437 | 0.026282 | -0.174858 | 0.051788 | -0.070743 | 0.048203 | -0.020468 | 0.016764 | 0.022485 | 0.033259 | 0.021878 | 0.031353 | 22.058 | No |
| rs10769716 | 11 | 6738952 | T/G | 0.098798 | 0.017847 | -0.123326 | 0.035188 | -0.072131 | 0.033274 | -0.024910 | 0.011419 | 0.004670 | 0.022806 | 0.039970 | 0.021331 | 30.645 | Yes |
| rs948847 | 11 | 57004344 | T/G | -0.077148 | 0.016121 | 0.070338 | 0.031788 | 0.066769 | 0.030070 | 0.016347 | 0.010360 | -0.024235 | 0.020861 | 0.001898 | 0.019572 | 22.902 | No |
| rs1784309 | 11 | 126823276 | C/T | -0.146150 | 0.027712 | 0.155406 | 0.054954 | 0.129177 | 0.050470 | 0.013267 | 0.017648 | -0.000352 | 0.035017 | -0.016240 | 0.032182 | 27.814 | No |
| rs73180684 | 13 | 38067994 | C/G | -0.334836 | 0.072936 | 0.427081 | 0.143411 | 0.246604 | 0.138204 | 0.084032 | 0.043895 | -0.275552 | 0.087671 | 0.125882 | 0.082999 | 21.076 | No |
| rs35734379 | 18 | 51337176 | A/G | 0.088915 | 0.018927 | -0.082330 | 0.038156 | -0.082918 | 0.035790 | -0.029814 | 0.012262 | 0.052789 | 0.024813 | 0.000016 | 0.023025 | 22.069 | No |

**Table S710:** Subjective well-being → Diastolic blood pressure (8 SNPs, 1 at the stricter selection threshold)

| | | | | Exposure | | | | | | Outcome | | | | | | | |
|---|---|---|---|---|---|---|---|---|---|---|---|---|---|---|---|---|---|
| SNP | Chr | Position (bp) | EA/OA | $\hat{\gamma}_o$ | SE | $\hat{\gamma}_f$ | SE | $\hat{\gamma}_m$ | SE | $\hat{\beta}_o$ | SE | $\hat{\beta}_f$ | SE | $\hat{\beta}_m$ | SE | $F$ | Strict |
| rs13254138 | 8 | 27286379 | A/G | -0.079147 | 0.017234 | 0.094250 | 0.033099 | 0.058507 | 0.030921 | -0.001122 | 0.010652 | 0.013256 | 0.021046 | -0.017115 | 0.019302 | 21.091 | No |
| rs35181671 | 8 | 129696384 | T/G | 0.090664 | 0.018559 | -0.113006 | 0.037173 | -0.050246 | 0.034100 | -0.012965 | 0.011351 | 0.016179 | 0.023423 | -0.005921 | 0.021376 | 23.865 | No |
| rs61829878 | 10 | 4484154 | T/C | 0.123437 | 0.026282 | -0.174858 | 0.051788 | -0.070743 | 0.048203 | -0.002795 | 0.016124 | 0.022627 | 0.032600 | -0.020388 | 0.030682 | 22.058 | No |
| rs10769716 | 11 | 6738952 | T/G | 0.098798 | 0.017847 | -0.123326 | 0.035188 | -0.072131 | 0.033274 | 0.006475 | 0.011013 | 0.018957 | 0.022229 | -0.027983 | 0.020807 | 30.645 | Yes |
| rs948847 | 11 | 57004344 | T/G | -0.077148 | 0.016121 | 0.070338 | 0.031788 | 0.066769 | 0.030070 | 0.013325 | 0.009993 | -0.023004 | 0.020371 | 0.006446 | 0.019156 | 22.902 | No |
| rs1784309 | 11 | 126823276 | C/T | -0.146150 | 0.027712 | 0.155406 | 0.054954 | 0.129177 | 0.050470 | 0.008741 | 0.017024 | -0.019485 | 0.034391 | 0.002373 | 0.031654 | 27.814 | No |
| rs73180684 | 13 | 38067994 | C/G | -0.334836 | 0.072936 | 0.427081 | 0.143411 | 0.246604 | 0.138204 | 0.016243 | 0.042631 | -0.057967 | 0.085799 | 0.053596 | 0.081229 | 21.076 | No |
| rs35734379 | 18 | 51337176 | A/G | 0.088915 | 0.018927 | -0.082330 | 0.038156 | -0.082918 | 0.035790 | 0.011141 | 0.011807 | -0.018283 | 0.024154 | -0.000217 | 0.022469 | 22.069 | No |

**Table S711:** Subjective well-being → Drinks per week (8 SNPs, 1 at the stricter selection threshold)

| | | | | Exposure | | | | | | Outcome | | | | | | | |
|---|---|---|---|---|---|---|---|---|---|---|---|---|---|---|---|---|---|
| SNP | Chr | Position (bp) | EA/OA | $\hat{\gamma}_o$ | SE | $\hat{\gamma}_f$ | SE | $\hat{\gamma}_m$ | SE | $\hat{\beta}_o$ | SE | $\hat{\beta}_f$ | SE | $\hat{\beta}_m$ | SE | $F$ | Strict |
| rs13254138 | 8 | 27286379 | A/G | -0.079147 | 0.017234 | 0.094250 | 0.033099 | 0.058507 | 0.030921 | -0.007070 | 0.018784 | -0.031101 | 0.036982 | 0.026367 | 0.033969 | 21.091 | No |
| rs35181671 | 8 | 129696384 | T/G | 0.090664 | 0.018559 | -0.113006 | 0.037173 | -0.050246 | 0.034100 | -0.015283 | 0.020343 | -0.011100 | 0.041177 | 0.041715 | 0.036805 | 23.865 | No |
| rs61829878 | 10 | 4484154 | T/C | 0.123437 | 0.026282 | -0.174858 | 0.051788 | -0.070743 | 0.048203 | 0.038459 | 0.028918 | -0.069372 | 0.056834 | -0.005007 | 0.053842 | 22.058 | No |
| rs10769716 | 11 | 6738952 | T/G | 0.098798 | 0.017847 | -0.123326 | 0.035188 | -0.072131 | 0.033274 | -0.011313 | 0.019338 | -0.002699 | 0.039064 | 0.037476 | 0.036928 | 30.645 | Yes |
| rs948847 | 11 | 57004344 | T/G | -0.077148 | 0.016121 | 0.070338 | 0.031788 | 0.066769 | 0.030070 | 0.013474 | 0.017532 | 0.008811 | 0.034959 | -0.039148 | 0.032933 | 22.902 | No |
| rs1784309 | 11 | 126823276 | C/T | -0.146150 | 0.027712 | 0.155406 | 0.054954 | 0.129177 | 0.050470 | -0.043255 | 0.030312 | 0.099252 | 0.061650 | -0.019704 | 0.058028 | 27.814 | No |
| rs73180684 | 13 | 38067994 | C/G | -0.334836 | 0.072936 | 0.427081 | 0.143411 | 0.246604 | 0.138204 | 0.107760 | 0.075814 | -0.053596 | 0.158682 | -0.102644 | 0.146585 | 21.076 | No |
| rs35734379 | 18 | 51337176 | A/G | 0.088915 | 0.018927 | -0.082330 | 0.038156 | -0.082918 | 0.035790 | -0.004700 | 0.020718 | -0.025451 | 0.041534 | 0.033643 | 0.038321 | 22.069 | No |

**Table S712:** Subjective well-being → Eczema (8 SNPs, 1 at the stricter selection threshold)

| | | | | Exposure | | | | | | Outcome | | | | | | | |
|---|---|---|---|---|---|---|---|---|---|---|---|---|---|---|---|---|---|
| SNP | Chr | Position (bp) | EA/OA | $\hat{\gamma}_o$ | SE | $\hat{\gamma}_f$ | SE | $\hat{\gamma}_m$ | SE | $\hat{\beta}_o$ | SE | $\hat{\beta}_f$ | SE | $\hat{\beta}_m$ | SE | $F$ | Strict |
| rs13254138 | 8 | 27286379 | A/G | -0.079147 | 0.017234 | 0.094250 | 0.033099 | 0.058507 | 0.030921 | -0.001743 | 0.001987 | -0.001967 | 0.003855 | 0.004584 | 0.003523 | 21.091 | No |
| rs35181671 | 8 | 129696384 | T/G | 0.090664 | 0.018559 | -0.113006 | 0.037173 | -0.050246 | 0.034100 | 0.000383 | 0.002114 | -0.001396 | 0.004287 | 0.000467 | 0.003898 | 23.865 | No |
| rs61829878 | 10 | 4484154 | T/C | 0.123437 | 0.026282 | -0.174858 | 0.051788 | -0.070743 | 0.048203 | -0.003434 | 0.002997 | 0.006332 | 0.005962 | 0.000662 | 0.005587 | 22.058 | No |
| rs10769716 | 11 | 6738952 | T/G | 0.098798 | 0.017847 | -0.123326 | 0.035188 | -0.072131 | 0.033274 | -0.002433 | 0.002037 | 0.000770 | 0.004065 | 0.003506 | 0.003793 | 30.645 | Yes |
| rs948847 | 11 | 57004344 | T/G | -0.077148 | 0.016121 | 0.070338 | 0.031788 | 0.066769 | 0.030070 | 0.002012 | 0.001848 | -0.002145 | 0.003728 | -0.001738 | 0.003489 | 22.902 | No |
| rs1784309 | 11 | 126823276 | C/T | -0.146150 | 0.027712 | 0.155406 | 0.054954 | 0.129177 | 0.050470 | 0.002014 | 0.003157 | -0.002013 | 0.006275 | -0.000652 | 0.005755 | 27.814 | No |
| rs73180684 | 13 | 38067994 | C/G | -0.334836 | 0.072936 | 0.427081 | 0.143411 | 0.246604 | 0.138204 | -0.007280 | 0.007913 | 0.000599 | 0.015629 | 0.013369 | 0.014828 | 21.076 | No |
| rs35734379 | 18 | 51337176 | A/G | 0.088915 | 0.018927 | -0.082330 | 0.038156 | -0.082918 | 0.035790 | -0.001103 | 0.002184 | -0.002385 | 0.004408 | 0.004056 | 0.004090 | 22.069 | No |

**Table S713:** Subjective well-being → Educational attainment (8 SNPs, 1 at the stricter selection threshold)

| | | | | Exposure | | | | | | Outcome | | | | | | | |
|---|---|---|---|---|---|---|---|---|---|---|---|---|---|---|---|---|---|
| SNP | Chr | Position (bp) | EA/OA | $\hat{\gamma}_o$ | SE | $\hat{\gamma}_f$ | SE | $\hat{\gamma}_m$ | SE | $\hat{\beta}_o$ | SE | $\hat{\beta}_f$ | SE | $\hat{\beta}_m$ | SE | $F$ | Strict |
| rs13254138 | 8 | 27286379 | A/G | -0.079147 | 0.017234 | 0.094250 | 0.033099 | 0.058507 | 0.030921 | 0.027897 | 0.009698 | -0.046314 | 0.018966 | 0.003929 | 0.017462 | 21.091 | No |
| rs35181671 | 8 | 129696384 | T/G | 0.090664 | 0.018559 | -0.113006 | 0.037173 | -0.050246 | 0.034100 | 0.015056 | 0.010352 | -0.041109 | 0.021151 | 0.024470 | 0.019358 | 23.865 | No |
| rs61829878 | 10 | 4484154 | T/C | 0.123437 | 0.026282 | -0.174858 | 0.051788 | -0.070743 | 0.048203 | -0.010191 | 0.014764 | 0.015017 | 0.029341 | 0.008661 | 0.027744 | 22.058 | No |
| rs10769716 | 11 | 6738952 | T/G | 0.098798 | 0.017847 | -0.123326 | 0.035188 | -0.072131 | 0.033274 | 0.002655 | 0.010114 | 0.008029 | 0.020098 | -0.004588 | 0.018842 | 30.645 | Yes |
| rs948847 | 11 | 57004344 | T/G | -0.077148 | 0.016121 | 0.070338 | 0.031788 | 0.066769 | 0.030070 | -0.002620 | 0.009185 | -0.030482 | 0.018407 | 0.016147 | 0.017356 | 22.902 | No |
| rs1784309 | 11 | 126823276 | C/T | -0.146150 | 0.027712 | 0.155406 | 0.054954 | 0.129177 | 0.050470 | 0.012258 | 0.015627 | 0.015982 | 0.031098 | -0.038636 | 0.028606 | 27.814 | No |
| rs73180684 | 13 | 38067994 | C/G | -0.334836 | 0.072936 | 0.427081 | 0.143411 | 0.246604 | 0.138204 | 0.046229 | 0.038985 | -0.054428 | 0.077075 | -0.013505 | 0.073662 | 21.076 | No |
| rs35734379 | 18 | 51337176 | A/G | 0.088915 | 0.018927 | -0.082330 | 0.038156 | -0.082918 | 0.035790 | -0.000522 | 0.010859 | 0.022577 | 0.021841 | -0.036238 | 0.020345 | 22.069 | No |

**Table S714:** Subjective well-being → Ever smoked (8 SNPs, 1 at the stricter selection threshold)

| | | | | Exposure | | | | | | Outcome | | | | | | | |
|---|---|---|---|---|---|---|---|---|---|---|---|---|---|---|---|---|---|
| SNP | Chr | Position (bp) | EA/OA | $\hat{\gamma}_o$ | SE | $\hat{\gamma}_f$ | SE | $\hat{\gamma}_m$ | SE | $\hat{\beta}_o$ | SE | $\hat{\beta}_f$ | SE | $\hat{\beta}_m$ | SE | $F$ | Strict |
| rs13254138 | 8 | 27286379 | A/G | -0.079147 | 0.017234 | 0.094250 | 0.033099 | 0.058507 | 0.030921 | 0.003974 | 0.005242 | -0.003477 | 0.010362 | 0.002446 | 0.009500 | 21.091 | No |
| rs35181671 | 8 | 129696384 | T/G | 0.090664 | 0.018559 | -0.113006 | 0.037173 | -0.050246 | 0.034100 | -0.012081 | 0.005588 | 0.017540 | 0.011521 | 0.003565 | 0.010508 | 23.865 | No |
| rs61829878 | 10 | 4484154 | T/C | 0.123437 | 0.026282 | -0.174858 | 0.051788 | -0.070743 | 0.048203 | -0.005743 | 0.007938 | 0.000541 | 0.016006 | 0.005658 | 0.015034 | 22.058 | No |
| rs10769716 | 11 | 6738952 | T/G | 0.098798 | 0.017847 | -0.123326 | 0.035188 | -0.072131 | 0.033274 | 0.002430 | 0.005411 | -0.008542 | 0.010931 | 0.000381 | 0.010228 | 30.645 | Yes |
| rs948847 | 11 | 57004344 | T/G | -0.077148 | 0.016121 | 0.070338 | 0.031788 | 0.066769 | 0.030070 | -0.011304 | 0.004914 | 0.003474 | 0.010005 | 0.018069 | 0.009396 | 22.902 | No |
| rs1784309 | 11 | 126823276 | C/T | -0.146150 | 0.027712 | 0.155406 | 0.054954 | 0.129177 | 0.050470 | -0.010157 | 0.008391 | 0.037594 | 0.016925 | -0.010847 | 0.015547 | 27.814 | No |
| rs73180684 | 13 | 38067994 | C/G | -0.334836 | 0.072936 | 0.427081 | 0.143411 | 0.246604 | 0.138204 | -0.067905 | 0.020856 | 0.069171 | 0.042015 | 0.052262 | 0.039751 | 21.076 | No |
| rs35734379 | 18 | 51337176 | A/G | 0.088915 | 0.018927 | -0.082330 | 0.038156 | -0.082918 | 0.035790 | 0.000191 | 0.005813 | 0.007724 | 0.011873 | -0.010813 | 0.011041 | 22.069 | No |

**Table S715:** Subjective well-being → Ever used cannabis (8 SNPs, 1 at the stricter selection threshold)

| | | | | Exposure | | | | | | Outcome | | | | | | | |
|---|---|---|---|---|---|---|---|---|---|---|---|---|---|---|---|---|---|
| SNP | Chr | Position (bp) | EA/OA | $\hat{\gamma}_o$ | SE | $\hat{\gamma}_f$ | SE | $\hat{\gamma}_m$ | SE | $\hat{\beta}_o$ | SE | $\hat{\beta}_f$ | SE | $\hat{\beta}_m$ | SE | $F$ | Strict |
| rs13254138 | 8 | 27286379 | A/G | -0.079147 | 0.017234 | 0.094250 | 0.033099 | 0.058507 | 0.030921 | 0.004689 | 0.007326 | -0.022357 | 0.014479 | 0.013785 | 0.013311 | 21.091 | No |
| rs35181671 | 8 | 129696384 | T/G | 0.090664 | 0.018559 | -0.113006 | 0.037173 | -0.050246 | 0.034100 | -0.007172 | 0.007930 | 0.018892 | 0.016125 | -0.005125 | 0.014436 | 23.865 | No |
| rs61829878 | 10 | 4484154 | T/C | 0.123437 | 0.026282 | -0.174858 | 0.051788 | -0.070743 | 0.048203 | -0.005752 | 0.011274 | -0.015133 | 0.022338 | 0.025310 | 0.021138 | 22.058 | No |
| rs10769716 | 11 | 6738952 | T/G | 0.098798 | 0.017847 | -0.123326 | 0.035188 | -0.072131 | 0.033274 | -0.000155 | 0.007546 | -0.007622 | 0.015296 | 0.008792 | 0.014458 | 30.645 | Yes |
| rs948847 | 11 | 57004344 | T/G | -0.077148 | 0.016121 | 0.070338 | 0.031788 | 0.066769 | 0.030070 | -0.008728 | 0.006842 | 0.021039 | 0.013689 | -0.007977 | 0.012897 | 22.902 | No |
| rs1784309 | 11 | 126823276 | C/T | -0.146150 | 0.027712 | 0.155406 | 0.054954 | 0.129177 | 0.050470 | 0.004453 | 0.011835 | -0.038304 | 0.024126 | 0.034183 | 0.022737 | 27.814 | No |
| rs73180684 | 13 | 38067994 | C/G | -0.334836 | 0.072936 | 0.427081 | 0.143411 | 0.246604 | 0.138204 | -0.023195 | 0.029633 | -0.031781 | 0.062275 | 0.080036 | 0.058017 | 21.076 | No |
| rs35734379 | 18 | 51337176 | A/G | 0.088915 | 0.018927 | -0.082330 | 0.038156 | -0.082918 | 0.035790 | 0.014451 | 0.008088 | -0.005076 | 0.016276 | -0.026306 | 0.015014 | 22.069 | No |

**Table S716:** Subjective well-being → $\text{FEV}_1$ (8 SNPs, 1 at the stricter selection threshold)

| | | | | Exposure | | | | | | Outcome | | | | | | | |
|---|---|---|---|---|---|---|---|---|---|---|---|---|---|---|---|---|---|
| SNP | Chr | Position (bp) | EA/OA | $\hat{\gamma}_o$ | SE | $\hat{\gamma}_f$ | SE | $\hat{\gamma}_m$ | SE | $\hat{\beta}_o$ | SE | $\hat{\beta}_f$ | SE | $\hat{\beta}_m$ | SE | $F$ | Strict |
| rs13254138 | 8 | 27286379 | A/G | -0.079147 | 0.017234 | 0.094250 | 0.033099 | 0.058507 | 0.030921 | -0.007888 | 0.009920 | 0.010519 | 0.019411 | 0.001746 | 0.017794 | 21.091 | No |
| rs35181671 | 8 | 129696384 | T/G | 0.090664 | 0.018559 | -0.113006 | 0.037173 | -0.050246 | 0.034100 | 0.028016 | 0.010554 | -0.056550 | 0.021567 | -0.003383 | 0.019634 | 23.865 | No |
| rs61829878 | 10 | 4484154 | T/C | 0.123437 | 0.026282 | -0.174858 | 0.051788 | -0.070743 | 0.048203 | 0.005643 | 0.014984 | 0.003816 | 0.029901 | -0.012690 | 0.028082 | 22.058 | No |
| rs10769716 | 11 | 6738952 | T/G | 0.098798 | 0.017847 | -0.123326 | 0.035188 | -0.072131 | 0.033274 | -0.007298 | 0.010230 | 0.021800 | 0.020485 | -0.009047 | 0.019156 | 30.645 | Yes |
| rs948847 | 11 | 57004344 | T/G | -0.077148 | 0.016121 | 0.070338 | 0.031788 | 0.066769 | 0.030070 | 0.008031 | 0.009272 | -0.014990 | 0.018701 | 0.010271 | 0.017579 | 22.902 | No |
| rs1784309 | 11 | 126823276 | C/T | -0.146150 | 0.027712 | 0.155406 | 0.054954 | 0.129177 | 0.050470 | -0.002083 | 0.015905 | 0.009096 | 0.031853 | 0.000514 | 0.029248 | 27.814 | No |
| rs73180684 | 13 | 38067994 | C/G | -0.334836 | 0.072936 | 0.427081 | 0.143411 | 0.246604 | 0.138204 | 0.026400 | 0.039263 | 0.017580 | 0.078076 | -0.062108 | 0.073798 | 21.076 | No |
| rs35734379 | 18 | 51337176 | A/G | 0.088915 | 0.018927 | -0.082330 | 0.038156 | -0.082918 | 0.035790 | -0.006556 | 0.010968 | 0.014062 | 0.022094 | -0.003478 | 0.020537 | 22.069 | No |

**Table S717:** Subjective well-being → Hay fever (8 SNPs, 1 at the stricter selection threshold)

| | | | | Exposure | | | | | | Outcome | | | | | | | |
|---|---|---|---|---|---|---|---|---|---|---|---|---|---|---|---|---|---|
| SNP | Chr | Position (bp) | EA/OA | $\hat{\gamma}_o$ | SE | $\hat{\gamma}_f$ | SE | $\hat{\gamma}_m$ | SE | $\hat{\beta}_o$ | SE | $\hat{\beta}_f$ | SE | $\hat{\beta}_m$ | SE | $F$ | Strict |
| rs13254138 | 8 | 27286379 | A/G | -0.079147 | 0.017234 | 0.094250 | 0.033099 | 0.058507 | 0.030921 | -0.000487 | 0.004314 | -0.000357 | 0.008646 | 0.003560 | 0.007949 | 21.091 | No |
| rs35181671 | 8 | 129696384 | T/G | 0.090664 | 0.018559 | -0.113006 | 0.037173 | -0.050246 | 0.034100 | -0.003554 | 0.004611 | 0.004473 | 0.009631 | 0.001115 | 0.008809 | 23.865 | No |
| rs61829878 | 10 | 4484154 | T/C | 0.123437 | 0.026282 | -0.174858 | 0.051788 | -0.070743 | 0.048203 | -0.004531 | 0.006536 | -0.000472 | 0.013285 | 0.007629 | 0.012506 | 22.058 | No |
| rs10769716 | 11 | 6738952 | T/G | 0.098798 | 0.017847 | -0.123326 | 0.035188 | -0.072131 | 0.033274 | 0.004555 | 0.004445 | 0.012487 | 0.009039 | -0.020888 | 0.008473 | 30.645 | Yes |
| rs948847 | 11 | 57004344 | T/G | -0.077148 | 0.016121 | 0.070338 | 0.031788 | 0.066769 | 0.030070 | -0.006748 | 0.004032 | 0.005410 | 0.008288 | 0.007797 | 0.007796 | 22.902 | No |
| rs1784309 | 11 | 126823276 | C/T | -0.146150 | 0.027712 | 0.155406 | 0.054954 | 0.129177 | 0.050470 | -0.003649 | 0.006882 | -0.007605 | 0.013973 | 0.021237 | 0.012894 | 27.814 | No |
| rs73180684 | 13 | 38067994 | C/G | -0.334836 | 0.072936 | 0.427081 | 0.143411 | 0.246604 | 0.138204 | 0.013816 | 0.017054 | -0.006617 | 0.034587 | -0.030941 | 0.032679 | 21.076 | No |
| rs35734379 | 18 | 51337176 | A/G | 0.088915 | 0.018927 | -0.082330 | 0.038156 | -0.082918 | 0.035790 | 0.002532 | 0.004757 | -0.000967 | 0.009813 | -0.000675 | 0.009120 | 22.069 | No |

**Table S718:** Subjective well-being → HDL cholesterol (8 SNPs, 1 at the stricter selection threshold)

| | | | | Exposure | | | | | | Outcome | | | | | | | |
|---|---|---|---|---|---|---|---|---|---|---|---|---|---|---|---|---|---|
| SNP | Chr | Position (bp) | EA/OA | $\hat{\gamma}_o$ | SE | $\hat{\gamma}_f$ | SE | $\hat{\gamma}_m$ | SE | $\hat{\beta}_o$ | SE | $\hat{\beta}_f$ | SE | $\hat{\beta}_m$ | SE | $F$ | Strict |
| rs13254138 | 8 | 27286379 | A/G | -0.079147 | 0.017234 | 0.094250 | 0.033099 | 0.058507 | 0.030921 | 0.002438 | 0.011147 | -0.038241 | 0.022099 | 0.028559 | 0.020322 | 21.091 | No |
| rs35181671 | 8 | 129696384 | T/G | 0.090664 | 0.018559 | -0.113006 | 0.037173 | -0.050246 | 0.034100 | -0.000810 | 0.011900 | -0.004822 | 0.024452 | 0.002139 | 0.022358 | 23.865 | No |
| rs61829878 | 10 | 4484154 | T/C | 0.123437 | 0.026282 | -0.174858 | 0.051788 | -0.070743 | 0.048203 | 0.014522 | 0.016957 | 0.038626 | 0.034005 | -0.054391 | 0.032091 | 22.058 | No |
| rs10769716 | 11 | 6738952 | T/G | 0.098798 | 0.017847 | -0.123326 | 0.035188 | -0.072131 | 0.033274 | -0.004182 | 0.011556 | -0.002224 | 0.023196 | 0.008897 | 0.021760 | 30.645 | Yes |
| rs948847 | 11 | 57004344 | T/G | -0.077148 | 0.016121 | 0.070338 | 0.031788 | 0.066769 | 0.030070 | 0.000960 | 0.010493 | 0.001189 | 0.021327 | -0.011950 | 0.020039 | 22.902 | No |
| rs1784309 | 11 | 126823276 | C/T | -0.146150 | 0.027712 | 0.155406 | 0.054954 | 0.129177 | 0.050470 | 0.016928 | 0.017886 | -0.009066 | 0.036241 | -0.047313 | 0.033335 | 27.814 | No |
| rs73180684 | 13 | 38067994 | C/G | -0.334836 | 0.072936 | 0.427081 | 0.143411 | 0.246604 | 0.138204 | 0.056999 | 0.044171 | -0.078725 | 0.089840 | -0.020109 | 0.086143 | 21.076 | No |
| rs35734379 | 18 | 51337176 | A/G | 0.088915 | 0.018927 | -0.082330 | 0.038156 | -0.082918 | 0.035790 | -0.003216 | 0.012440 | 0.034509 | 0.025298 | -0.023857 | 0.023473 | 22.069 | No |

**Table S719:** Subjective well-being → Height (8 SNPs, 1 at the stricter selection threshold)

| | | | | Exposure | | | | | | Outcome | | | | | | | |
|---|---|---|---|---|---|---|---|---|---|---|---|---|---|---|---|---|---|
| SNP | Chr | Position (bp) | EA/OA | $\hat{\gamma}_o$ | SE | $\hat{\gamma}_f$ | SE | $\hat{\gamma}_m$ | SE | $\hat{\beta}_o$ | SE | $\hat{\beta}_f$ | SE | $\hat{\beta}_m$ | SE | $F$ | Strict |
| rs13254138 | 8 | 27286379 | A/G | -0.079147 | 0.017234 | 0.094250 | 0.033099 | 0.058507 | 0.030921 | 0.016568 | 0.008716 | -0.021618 | 0.016913 | -0.003574 | 0.015641 | 21.091 | No |
| rs35181671 | 8 | 129696384 | T/G | 0.090664 | 0.018559 | -0.113006 | 0.037173 | -0.050246 | 0.034100 | 0.005818 | 0.009316 | 0.006446 | 0.018892 | -0.004668 | 0.017353 | 23.865 | No |
| rs61829878 | 10 | 4484154 | T/C | 0.123437 | 0.026282 | -0.174858 | 0.051788 | -0.070743 | 0.048203 | 0.010624 | 0.013325 | 0.016524 | 0.026118 | -0.042304 | 0.024761 | 22.058 | No |
| rs10769716 | 11 | 6738952 | T/G | 0.098798 | 0.017847 | -0.123326 | 0.035188 | -0.072131 | 0.033274 | -0.007123 | 0.009146 | -0.003793 | 0.018009 | 0.021953 | 0.016902 | 30.645 | Yes |
| rs948847 | 11 | 57004344 | T/G | -0.077148 | 0.016121 | 0.070338 | 0.031788 | 0.066769 | 0.030070 | 0.003518 | 0.008312 | -0.025605 | 0.016469 | 0.008283 | 0.015570 | 22.902 | No |
| rs1784309 | 11 | 126823276 | C/T | -0.146150 | 0.027712 | 0.155406 | 0.054954 | 0.129177 | 0.050470 | 0.019223 | 0.014129 | -0.021976 | 0.027801 | -0.008529 | 0.025650 | 27.814 | No |
| rs73180684 | 13 | 38067994 | C/G | -0.334836 | 0.072936 | 0.427081 | 0.143411 | 0.246604 | 0.138204 | -0.027179 | 0.035120 | 0.001664 | 0.068517 | 0.026686 | 0.065763 | 21.076 | No |
| rs35734379 | 18 | 51337176 | A/G | 0.088915 | 0.018927 | -0.082330 | 0.038156 | -0.082918 | 0.035790 | -0.024422 | 0.009829 | 0.051092 | 0.019561 | -0.016991 | 0.018249 | 22.069 | No |

**Table S720:** Subjective well-being → Hourly income (8 SNPs, 1 at the stricter selection threshold)

| | | | | Exposure | | | | | | Outcome | | | | | | | |
|---|---|---|---|---|---|---|---|---|---|---|---|---|---|---|---|---|---|
| SNP | Chr | Position (bp) | EA/OA | $\hat{\gamma}_o$ | SE | $\hat{\gamma}_f$ | SE | $\hat{\gamma}_m$ | SE | $\hat{\beta}_o$ | SE | $\hat{\beta}_f$ | SE | $\hat{\beta}_m$ | SE | $F$ | Strict |
| rs13254138 | 8 | 27286379 | A/G | -0.079147 | 0.017234 | 0.094250 | 0.033099 | 0.058507 | 0.030921 | 0.001687 | 0.012858 | -0.007438 | 0.023175 | 0.015007 | 0.020919 | 21.091 | No |
| rs35181671 | 8 | 129696384 | T/G | 0.090664 | 0.018559 | -0.113006 | 0.037173 | -0.050246 | 0.034100 | 0.015574 | 0.013671 | -0.040348 | 0.025858 | 0.030008 | 0.023170 | 23.865 | No |
| rs61829878 | 10 | 4484154 | T/C | 0.123437 | 0.026282 | -0.174858 | 0.051788 | -0.070743 | 0.048203 | -0.002176 | 0.019480 | -0.009746 | 0.035771 | 0.014776 | 0.033538 | 22.058 | No |
| rs10769716 | 11 | 6738952 | T/G | 0.098798 | 0.017847 | -0.123326 | 0.035188 | -0.072131 | 0.033274 | -0.008075 | 0.013229 | 0.015231 | 0.024278 | 0.008713 | 0.022526 | 30.645 | Yes |
| rs948847 | 11 | 57004344 | T/G | -0.077148 | 0.016121 | 0.070338 | 0.031788 | 0.066769 | 0.030070 | 0.001264 | 0.012000 | 0.005854 | 0.022341 | -0.020141 | 0.020741 | 22.902 | No |
| rs1784309 | 11 | 126823276 | C/T | -0.146150 | 0.027712 | 0.155406 | 0.054954 | 0.129177 | 0.050470 | 0.013765 | 0.020522 | -0.002155 | 0.037916 | -0.040143 | 0.034395 | 27.814 | No |
| rs73180684 | 13 | 38067994 | C/G | -0.334836 | 0.072936 | 0.427081 | 0.143411 | 0.246604 | 0.138204 | 0.029587 | 0.050031 | 0.005817 | 0.095039 | -0.093909 | 0.088129 | 21.076 | No |
| rs35734379 | 18 | 51337176 | A/G | 0.088915 | 0.018927 | -0.082330 | 0.038156 | -0.082918 | 0.035790 | 0.017193 | 0.014201 | -0.042817 | 0.026405 | 0.007833 | 0.024199 | 22.069 | No |

**Table S721:** Subjective well-being → Household income (8 SNPs, 1 at the stricter selection threshold)

| | | | | Exposure | | | | | | Outcome | | | | | | | |
|---|---|---|---|---|---|---|---|---|---|---|---|---|---|---|---|---|---|
| SNP | Chr | Position (bp) | EA/OA | $\hat{\gamma}_o$ | SE | $\hat{\gamma}_f$ | SE | $\hat{\gamma}_m$ | SE | $\hat{\beta}_o$ | SE | $\hat{\beta}_f$ | SE | $\hat{\beta}_m$ | SE | $F$ | Strict |
| rs13254138 | 8 | 27286379 | A/G | -0.079147 | 0.017234 | 0.094250 | 0.033099 | 0.058507 | 0.030921 | 0.012984 | 0.010448 | 0.002356 | 0.020234 | -0.029850 | 0.018489 | 21.091 | No |
| rs35181671 | 8 | 129696384 | T/G | 0.090664 | 0.018559 | -0.113006 | 0.037173 | -0.050246 | 0.034100 | 0.019274 | 0.011126 | -0.038328 | 0.022392 | 0.008499 | 0.020342 | 23.865 | No |
| rs61829878 | 10 | 4484154 | T/C | 0.123437 | 0.026282 | -0.174858 | 0.051788 | -0.070743 | 0.048203 | 0.020276 | 0.015807 | -0.048848 | 0.030981 | 0.011400 | 0.029141 | 22.058 | No |
| rs10769716 | 11 | 6738952 | T/G | 0.098798 | 0.017847 | -0.123326 | 0.035188 | -0.072131 | 0.033274 | 0.005609 | 0.010777 | 0.011771 | 0.021261 | -0.013522 | 0.019828 | 30.645 | Yes |
| rs948847 | 11 | 57004344 | T/G | -0.077148 | 0.016121 | 0.070338 | 0.031788 | 0.066769 | 0.030070 | 0.010876 | 0.009806 | -0.020471 | 0.019393 | 0.000020 | 0.018172 | 22.902 | No |
| rs1784309 | 11 | 126823276 | C/T | -0.146150 | 0.027712 | 0.155406 | 0.054954 | 0.129177 | 0.050470 | 0.010318 | 0.016668 | 0.014172 | 0.032758 | -0.051504 | 0.029955 | 27.814 | No |
| rs73180684 | 13 | 38067994 | C/G | -0.334836 | 0.072936 | 0.427081 | 0.143411 | 0.246604 | 0.138204 | 0.006003 | 0.041698 | 0.109450 | 0.082041 | -0.090718 | 0.077638 | 21.076 | No |
| rs35734379 | 18 | 51337176 | A/G | 0.088915 | 0.018927 | -0.082330 | 0.038156 | -0.082918 | 0.035790 | 0.003739 | 0.011586 | -0.018161 | 0.023134 | -0.000860 | 0.021417 | 22.069 | No |

**Table S722:** Subjective well-being → Migraine (8 SNPs, 1 at the stricter selection threshold)

| | | | | Exposure | | | | | | Outcome | | | | | | | |
|---|---|---|---|---|---|---|---|---|---|---|---|---|---|---|---|---|---|
| SNP | Chr | Position (bp) | EA/OA | $\hat{\gamma}_o$ | SE | $\hat{\gamma}_f$ | SE | $\hat{\gamma}_m$ | SE | $\hat{\beta}_o$ | SE | $\hat{\beta}_f$ | SE | $\hat{\beta}_m$ | SE | $F$ | Strict |
| rs13254138 | 8 | 27286379 | A/G | -0.079147 | 0.017234 | 0.094250 | 0.033099 | 0.058507 | 0.030921 | 0.001345 | 0.003430 | 0.000281 | 0.006666 | 0.000731 | 0.006099 | 21.091 | No |
| rs35181671 | 8 | 129696384 | T/G | 0.090664 | 0.018559 | -0.113006 | 0.037173 | -0.050246 | 0.034100 | 0.003451 | 0.003653 | -0.002109 | 0.007437 | -0.005379 | 0.006763 | 23.865 | No |
| rs61829878 | 10 | 4484154 | T/C | 0.123437 | 0.026282 | -0.174858 | 0.051788 | -0.070743 | 0.048203 | -0.007654 | 0.005168 | 0.003723 | 0.010323 | 0.008466 | 0.009758 | 22.058 | No |
| rs10769716 | 11 | 6738952 | T/G | 0.098798 | 0.017847 | -0.123326 | 0.035188 | -0.072131 | 0.033274 | 0.005367 | 0.003521 | 0.011719 | 0.007019 | -0.021544 | 0.006554 | 30.645 | Yes |
| rs948847 | 11 | 57004344 | T/G | -0.077148 | 0.016121 | 0.070338 | 0.031788 | 0.066769 | 0.030070 | -0.001744 | 0.003195 | 0.006345 | 0.006451 | -0.004830 | 0.006053 | 22.902 | No |
| rs1784309 | 11 | 126823276 | C/T | -0.146150 | 0.027712 | 0.155406 | 0.054954 | 0.129177 | 0.050470 | 0.002229 | 0.005456 | 0.001260 | 0.010929 | -0.003811 | 0.010036 | 27.814 | No |
| rs73180684 | 13 | 38067994 | C/G | -0.334836 | 0.072936 | 0.427081 | 0.143411 | 0.246604 | 0.138204 | 0.009381 | 0.013591 | 0.020311 | 0.027158 | -0.032119 | 0.025564 | 21.076 | No |
| rs35734379 | 18 | 51337176 | A/G | 0.088915 | 0.018927 | -0.082330 | 0.038156 | -0.082918 | 0.035790 | -0.006341 | 0.003776 | -0.004308 | 0.007648 | 0.016364 | 0.007100 | 22.069 | No |

**Table S723:** Subjective well-being → Morningness (8 SNPs, 1 at the stricter selection threshold)

| | | | | Exposure | | | | | | Outcome | | | | | | | |
|---|---|---|---|---|---|---|---|---|---|---|---|---|---|---|---|---|---|
| SNP | Chr | Position (bp) | EA/OA | $\hat{\gamma}_o$ | SE | $\hat{\gamma}_f$ | SE | $\hat{\gamma}_m$ | SE | $\hat{\beta}_o$ | SE | $\hat{\beta}_f$ | SE | $\hat{\beta}_m$ | SE | $F$ | Strict |
| rs13254138 | 8 | 27286379 | A/G | -0.079147 | 0.017234 | 0.094250 | 0.033099 | 0.058507 | 0.030921 | 0.001133 | 0.010765 | 0.013065 | 0.021048 | -0.026736 | 0.019280 | 21.091 | No |
| rs35181671 | 8 | 129696384 | T/G | 0.090664 | 0.018559 | -0.113006 | 0.037173 | -0.050246 | 0.034100 | -0.010849 | 0.011467 | 0.015019 | 0.023399 | -0.001627 | 0.021303 | 23.865 | No |
| rs61829878 | 10 | 4484154 | T/C | 0.123437 | 0.026282 | -0.174858 | 0.051788 | -0.070743 | 0.048203 | -0.013342 | 0.016268 | 0.036426 | 0.032459 | -0.005897 | 0.030494 | 22.058 | No |
| rs10769716 | 11 | 6738952 | T/G | 0.098798 | 0.017847 | -0.123326 | 0.035188 | -0.072131 | 0.033274 | -0.004734 | 0.011076 | -0.014351 | 0.022172 | 0.016112 | 0.020735 | 30.645 | Yes |
| rs948847 | 11 | 57004344 | T/G | -0.077148 | 0.016121 | 0.070338 | 0.031788 | 0.066769 | 0.030070 | 0.013614 | 0.010052 | -0.009084 | 0.020293 | -0.024370 | 0.019041 | 22.902 | No |
| rs1784309 | 11 | 126823276 | C/T | -0.146150 | 0.027712 | 0.155406 | 0.054954 | 0.129177 | 0.050470 | -0.001674 | 0.017172 | -0.036799 | 0.034334 | 0.036737 | 0.031512 | 27.814 | No |
| rs73180684 | 13 | 38067994 | C/G | -0.334836 | 0.072936 | 0.427081 | 0.143411 | 0.246604 | 0.138204 | -0.007753 | 0.042690 | 0.128643 | 0.085500 | -0.081420 | 0.080719 | 21.076 | No |
| rs35734379 | 18 | 51337176 | A/G | 0.088915 | 0.018927 | -0.082330 | 0.038156 | -0.082918 | 0.035790 | 0.005691 | 0.011883 | -0.004494 | 0.024075 | 0.000253 | 0.022374 | 22.069 | No |

**Table S724:** Subjective well-being → Myopia (8 SNPs, 1 at the stricter selection threshold)

| | | | | Exposure | | | | | | Outcome | | | | | | | |
|---|---|---|---|---|---|---|---|---|---|---|---|---|---|---|---|---|---|
| SNP | Chr | Position (bp) | EA/OA | $\hat{\gamma}_o$ | SE | $\hat{\gamma}_f$ | SE | $\hat{\gamma}_m$ | SE | $\hat{\beta}_o$ | SE | $\hat{\beta}_f$ | SE | $\hat{\beta}_m$ | SE | $F$ | Strict |
| rs13254138 | 8 | 27286379 | A/G | -0.079147 | 0.017234 | 0.094250 | 0.033099 | 0.058507 | 0.030921 | -0.011800 | 0.007968 | 0.012232 | 0.013716 | 0.008952 | 0.012406 | 21.091 | No |
| rs35181671 | 8 | 129696384 | T/G | 0.090664 | 0.018559 | -0.113006 | 0.037173 | -0.050246 | 0.034100 | 0.005692 | 0.008608 | -0.004484 | 0.015428 | -0.005150 | 0.013706 | 23.865 | No |
| rs61829878 | 10 | 4484154 | T/C | 0.123437 | 0.026282 | -0.174858 | 0.051788 | -0.070743 | 0.048203 | -0.001621 | 0.012133 | -0.002234 | 0.021309 | 0.008623 | 0.019805 | 22.058 | No |
| rs10769716 | 11 | 6738952 | T/G | 0.098798 | 0.017847 | -0.123326 | 0.035188 | -0.072131 | 0.033274 | -0.009240 | 0.008226 | 0.012950 | 0.014471 | 0.008193 | 0.013432 | 30.645 | Yes |
| rs948847 | 11 | 57004344 | T/G | -0.077148 | 0.016121 | 0.070338 | 0.031788 | 0.066769 | 0.030070 | -0.001386 | 0.007476 | 0.008064 | 0.013195 | -0.003915 | 0.012245 | 22.902 | No |
| rs1784309 | 11 | 126823276 | C/T | -0.146150 | 0.027712 | 0.155406 | 0.054954 | 0.129177 | 0.050470 | 0.012795 | 0.012723 | -0.001472 | 0.022486 | -0.030437 | 0.020440 | 27.814 | No |
| rs73180684 | 13 | 38067994 | C/G | -0.334836 | 0.072936 | 0.427081 | 0.143411 | 0.246604 | 0.138204 | 0.041647 | 0.032350 | -0.059772 | 0.055316 | -0.005951 | 0.052918 | 21.076 | No |
| rs35734379 | 18 | 51337176 | A/G | 0.088915 | 0.018927 | -0.082330 | 0.038156 | -0.082918 | 0.035790 | -0.001564 | 0.008788 | -0.012420 | 0.015745 | 0.022442 | 0.014394 | 22.069 | No |

**Table S725:** Subjective well-being → Neuroticism (8 SNPs, 1 at the stricter selection threshold)

| | | | | Exposure | | | | | | Outcome | | | | | | | |
|---|---|---|---|---|---|---|---|---|---|---|---|---|---|---|---|---|---|
| SNP | Chr | Position (bp) | EA/OA | $\hat{\gamma}_o$ | SE | $\hat{\gamma}_f$ | SE | $\hat{\gamma}_m$ | SE | $\hat{\beta}_o$ | SE | $\hat{\beta}_f$ | SE | $\hat{\beta}_m$ | SE | $F$ | Strict |
| rs13254138 | 8 | 27286379 | A/G | -0.079147 | 0.017234 | 0.094250 | 0.033099 | 0.058507 | 0.030921 | 0.019063 | 0.011854 | -0.031128 | 0.022807 | -0.012556 | 0.020832 | 21.091 | No |
| rs35181671 | 8 | 129696384 | T/G | 0.090664 | 0.018559 | -0.113006 | 0.037173 | -0.050246 | 0.034100 | 0.004313 | 0.012610 | 0.002254 | 0.025469 | -0.017694 | 0.023205 | 23.865 | No |
| rs61829878 | 10 | 4484154 | T/C | 0.123437 | 0.026282 | -0.174858 | 0.051788 | -0.070743 | 0.048203 | -0.017168 | 0.017956 | 0.027734 | 0.035278 | 0.019025 | 0.033352 | 22.058 | No |
| rs10769716 | 11 | 6738952 | T/G | 0.098798 | 0.017847 | -0.123326 | 0.035188 | -0.072131 | 0.033274 | -0.014592 | 0.012231 | 0.006222 | 0.024302 | 0.022851 | 0.022643 | 30.645 | Yes |
| rs948847 | 11 | 57004344 | T/G | -0.077148 | 0.016121 | 0.070338 | 0.031788 | 0.066769 | 0.030070 | 0.010413 | 0.011077 | 0.020079 | 0.022026 | -0.030667 | 0.020622 | 22.902 | No |
| rs1784309 | 11 | 126823276 | C/T | -0.146150 | 0.027712 | 0.155406 | 0.054954 | 0.129177 | 0.050470 | 0.026101 | 0.018913 | -0.022905 | 0.037280 | -0.004730 | 0.034188 | 27.814 | No |
| rs73180684 | 13 | 38067994 | C/G | -0.334836 | 0.072936 | 0.427081 | 0.143411 | 0.246604 | 0.138204 | 0.053621 | 0.047870 | -0.172041 | 0.091558 | 0.113853 | 0.086109 | 21.076 | No |
| rs35734379 | 18 | 51337176 | A/G | 0.088915 | 0.018927 | -0.082330 | 0.038156 | -0.082918 | 0.035790 | -0.017145 | 0.013131 | 0.045938 | 0.026262 | -0.013852 | 0.024329 | 22.069 | No |

**Table S726:** Subjective well-being → Non-HDL cholesterol (8 SNPs, 1 at the stricter selection threshold)

| | | | | Exposure | | | | | | Outcome | | | | | | | |
|---|---|---|---|---|---|---|---|---|---|---|---|---|---|---|---|---|---|
| SNP | Chr | Position (bp) | EA/OA | $\hat{\gamma}_o$ | SE | $\hat{\gamma}_f$ | SE | $\hat{\gamma}_m$ | SE | $\hat{\beta}_o$ | SE | $\hat{\beta}_f$ | SE | $\hat{\beta}_m$ | SE | $F$ | Strict |
| rs13254138 | 8 | 27286379 | A/G | -0.079147 | 0.017234 | 0.094250 | 0.033099 | 0.058507 | 0.030921 | -0.004405 | 0.010811 | -0.015473 | 0.021349 | 0.019204 | 0.019618 | 21.091 | No |
| rs35181671 | 8 | 129696384 | T/G | 0.090664 | 0.018559 | -0.113006 | 0.037173 | -0.050246 | 0.034100 | -0.012277 | 0.011532 | 0.023938 | 0.023716 | -0.009673 | 0.021649 | 23.865 | No |
| rs61829878 | 10 | 4484154 | T/C | 0.123437 | 0.026282 | -0.174858 | 0.051788 | -0.070743 | 0.048203 | 0.010587 | 0.016459 | 0.005624 | 0.033027 | -0.024977 | 0.031196 | 22.058 | No |
| rs10769716 | 11 | 6738952 | T/G | 0.098798 | 0.017847 | -0.123326 | 0.035188 | -0.072131 | 0.033274 | 0.010008 | 0.011200 | 0.004915 | 0.022473 | -0.023967 | 0.021077 | 30.645 | Yes |
| rs948847 | 11 | 57004344 | T/G | -0.077148 | 0.016121 | 0.070338 | 0.031788 | 0.066769 | 0.030070 | 0.010541 | 0.010162 | 0.005047 | 0.020666 | -0.015422 | 0.019434 | 22.902 | No |
| rs1784309 | 11 | 126823276 | C/T | -0.146150 | 0.027712 | 0.155406 | 0.054954 | 0.129177 | 0.050470 | -0.020406 | 0.017321 | 0.035961 | 0.034963 | 0.020484 | 0.032182 | 27.814 | No |
| rs73180684 | 13 | 38067994 | C/G | -0.334836 | 0.072936 | 0.427081 | 0.143411 | 0.246604 | 0.138204 | -0.053807 | 0.043307 | 0.025409 | 0.086948 | 0.091150 | 0.082641 | 21.076 | No |
| rs35734379 | 18 | 51337176 | A/G | 0.088915 | 0.018927 | -0.082330 | 0.038156 | -0.082918 | 0.035790 | -0.001233 | 0.012033 | 0.010908 | 0.024413 | 0.003021 | 0.022722 | 22.069 | No |

**Table S727:** Subjective well-being $\rightarrow$ Number of children (8 SNPs, 1 at the stricter selection threshold)

| | | | | Exposure | | | | | | Outcome | | | | | | | |
|---|---|---|---|---|---|---|---|---|---|---|---|---|---|---|---|---|---|
| SNP | Chr | Position (bp) | EA/OA | $\hat{\gamma}_o$ | SE | $\hat{\gamma}_f$ | SE | $\hat{\gamma}_m$ | SE | $\hat{\beta}_o$ | SE | $\hat{\beta}_f$ | SE | $\hat{\beta}_m$ | SE | $F$ | Strict |
| rs13254138 | 8 | 27286379 | A/G | -0.079147 | 0.017234 | 0.094250 | 0.033099 | 0.058507 | 0.030921 | 0.010944 | 0.010652 | 0.012188 | 0.020851 | -0.034520 | 0.019103 | 21.091 | No |
| rs35181671 | 8 | 129696384 | T/G | 0.090664 | 0.018559 | -0.113006 | 0.037173 | -0.050246 | 0.034100 | 0.002332 | 0.011355 | 0.004155 | 0.023184 | -0.006876 | 0.021111 | 23.865 | No |
| rs61829878 | 10 | 4484154 | T/C | 0.123437 | 0.026282 | -0.174858 | 0.051788 | -0.070743 | 0.048203 | 0.029316 | 0.016102 | -0.030868 | 0.032174 | -0.021515 | 0.030239 | 22.058 | No |
| rs10769716 | 11 | 6738952 | T/G | 0.098798 | 0.017847 | -0.123326 | 0.035188 | -0.072131 | 0.033274 | 0.019859 | 0.010965 | -0.023474 | 0.021986 | -0.020825 | 0.020562 | 30.645 | Yes |
| rs948847 | 11 | 57004344 | T/G | -0.077148 | 0.016121 | 0.070338 | 0.031788 | 0.066769 | 0.030070 | -0.020301 | 0.009955 | 0.013496 | 0.020112 | 0.019570 | 0.018871 | 22.902 | No |
| rs1784309 | 11 | 126823276 | C/T | -0.146150 | 0.027712 | 0.155406 | 0.054954 | 0.129177 | 0.050470 | 0.011316 | 0.016987 | -0.051617 | 0.034010 | 0.045608 | 0.031221 | 27.814 | No |
| rs73180684 | 13 | 38067994 | C/G | -0.334836 | 0.072936 | 0.427081 | 0.143411 | 0.246604 | 0.138204 | 0.005940 | 0.042261 | 0.075949 | 0.084519 | -0.081857 | 0.079808 | 21.076 | No |
| rs35734379 | 18 | 51337176 | A/G | 0.088915 | 0.018927 | -0.082330 | 0.038156 | -0.082918 | 0.035790 | -0.007063 | 0.011770 | 0.017780 | 0.023870 | 0.005210 | 0.022185 | 22.069 | No |

**Table S728:** Subjective well-being $\rightarrow$ Self-rated health (8 SNPs, 1 at the stricter selection threshold)

| | | | | Exposure | | | | | | Outcome | | | | | | | |
|---|---|---|---|---|---|---|---|---|---|---|---|---|---|---|---|---|---|
| SNP | Chr | Position (bp) | EA/OA | $\hat{\gamma}_o$ | SE | $\hat{\gamma}_f$ | SE | $\hat{\gamma}_m$ | SE | $\hat{\beta}_o$ | SE | $\hat{\beta}_f$ | SE | $\hat{\beta}_m$ | SE | $F$ | Strict |
| rs13254138 | 8 | 27286379 | A/G | -0.079147 | 0.017234 | 0.094250 | 0.033099 | 0.058507 | 0.030921 | -0.013155 | 0.010691 | 0.029643 | 0.020915 | 0.009481 | 0.019168 | 21.091 | No |
| rs35181671 | 8 | 129696384 | T/G | 0.090664 | 0.018559 | -0.113006 | 0.037173 | -0.050246 | 0.034100 | 0.028953 | 0.011395 | -0.033294 | 0.023263 | -0.012753 | 0.021197 | 23.865 | No |
| rs61829878 | 10 | 4484154 | T/C | 0.123437 | 0.026282 | -0.174858 | 0.051788 | -0.070743 | 0.048203 | 0.034292 | 0.016167 | -0.013283 | 0.032242 | -0.060920 | 0.030300 | 22.058 | No |
| rs10769716 | 11 | 6738952 | T/G | 0.098798 | 0.017847 | -0.123326 | 0.035188 | -0.072131 | 0.033274 | 0.022073 | 0.011019 | -0.021467 | 0.022038 | -0.017262 | 0.020620 | 30.645 | Yes |
| rs948847 | 11 | 57004344 | T/G | -0.077148 | 0.016121 | 0.070338 | 0.031788 | 0.066769 | 0.030070 | 0.000583 | 0.010004 | -0.013749 | 0.020177 | -0.001310 | 0.018946 | 22.902 | No |
| rs1784309 | 11 | 126823276 | C/T | -0.146150 | 0.027712 | 0.155406 | 0.054954 | 0.129177 | 0.050470 | -0.007870 | 0.017077 | 0.014948 | 0.034133 | -0.011283 | 0.031343 | 27.814 | No |
| rs73180684 | 13 | 38067994 | C/G | -0.334836 | 0.072936 | 0.427081 | 0.143411 | 0.246604 | 0.138204 | -0.001582 | 0.042499 | 0.010580 | 0.084747 | -0.004648 | 0.080087 | 21.076 | No |
| rs35734379 | 18 | 51337176 | A/G | 0.088915 | 0.018927 | -0.082330 | 0.038156 | -0.082918 | 0.035790 | 0.030674 | 0.011828 | -0.033773 | 0.023945 | -0.017507 | 0.022262 | 22.069 | No |

**Table S729:** Subjective well-being $\rightarrow$ Systolic blood pressure (8 SNPs, 1 at the stricter selection threshold)

| | | | | Exposure | | | | | | Outcome | | | | | | | |
|---|---|---|---|---|---|---|---|---|---|---|---|---|---|---|---|---|---|
| SNP | Chr | Position (bp) | EA/OA | $\hat{\gamma}_o$ | SE | $\hat{\gamma}_f$ | SE | $\hat{\gamma}_m$ | SE | $\hat{\beta}_o$ | SE | $\hat{\beta}_f$ | SE | $\hat{\beta}_m$ | SE | $F$ | Strict |
| rs13254138 | 8 | 27286379 | A/G | -0.079147 | 0.017234 | 0.094250 | 0.033099 | 0.058507 | 0.030921 | -0.000578 | 0.010651 | 0.006360 | 0.020988 | -0.010182 | 0.019249 | 21.091 | No |
| rs35181671 | 8 | 129696384 | T/G | 0.090664 | 0.018559 | -0.113006 | 0.037173 | -0.050246 | 0.034100 | -0.019049 | 0.011353 | 0.019330 | 0.023369 | 0.006825 | 0.021319 | 23.865 | No |
| rs61829878 | 10 | 4484154 | T/C | 0.123437 | 0.026282 | -0.174858 | 0.051788 | -0.070743 | 0.048203 | -0.005948 | 0.016126 | 0.011533 | 0.032509 | -0.014330 | 0.030585 | 22.058 | No |
| rs10769716 | 11 | 6738952 | T/G | 0.098798 | 0.017847 | -0.123326 | 0.035188 | -0.072131 | 0.033274 | -0.001207 | 0.011015 | 0.028963 | 0.022171 | -0.027229 | 0.020743 | 30.645 | Yes |
| rs948847 | 11 | 57004344 | T/G | -0.077148 | 0.016121 | 0.070338 | 0.031788 | 0.066769 | 0.030070 | 0.018000 | 0.009991 | -0.031932 | 0.020303 | 0.007747 | 0.019090 | 22.902 | No |
| rs1784309 | 11 | 126823276 | C/T | -0.146150 | 0.027712 | 0.155406 | 0.054954 | 0.129177 | 0.050470 | 0.010649 | 0.017029 | -0.006868 | 0.034305 | -0.019402 | 0.031566 | 27.814 | No |
| rs73180684 | 13 | 38067994 | C/G | -0.334836 | 0.072936 | 0.427081 | 0.143411 | 0.246604 | 0.138204 | 0.017184 | 0.042743 | -0.043600 | 0.085659 | 0.018071 | 0.081068 | 21.076 | No |
| rs35734379 | 18 | 51337176 | A/G | 0.088915 | 0.018927 | -0.082330 | 0.038156 | -0.082918 | 0.035790 | 0.007571 | 0.011809 | 0.003205 | 0.024080 | -0.013661 | 0.022388 | 22.069 | No |

### Systolic blood pressure

**Table S730:** Systolic blood pressure $\rightarrow$ Age at first birth (17 SNPs, 0 at the stricter selection threshold)

| | | | | Exposure | | | | | | Outcome | | | | | | | |
|---|---|---|---|---|---|---|---|---|---|---|---|---|---|---|---|---|---|
| SNP | Chr | Position (bp) | EA/OA | $\hat{\gamma}_o$ | SE | $\hat{\gamma}_f$ | SE | $\hat{\gamma}_m$ | SE | $\hat{\beta}_o$ | SE | $\hat{\beta}_f$ | SE | $\hat{\beta}_m$ | SE | $F$ | Strict |
| rs41275494 | 1 | 11894133 | G/A | -0.101231 | 0.021797 | 0.036685 | 0.044309 | 0.016005 | 0.041133 | 0.003490 | 0.034128 | 0.005211 | 0.071933 | -0.016361 | 0.066544 | 21.569 | No |
| rs2235937 | 1 | 29631909 | G/A | 0.054307 | 0.011856 | -0.054366 | 0.023757 | -0.038325 | 0.022352 | 0.004923 | 0.018325 | 0.070559 | 0.037229 | -0.078663 | 0.034986 | 20.981 | No |
| rs56066659 | 1 | 39353939 | C/T | -0.061712 | 0.012830 | 0.132899 | 0.025980 | -0.018281 | 0.024334 | 0.012797 | 0.019768 | -0.044905 | 0.042159 | 0.023856 | 0.039340 | 23.136 | No |
| rs819909 | 1 | 99762785 | A/G | 0.051200 | 0.009899 | -0.054660 | 0.020094 | -0.038607 | 0.018722 | -0.009911 | 0.015296 | 0.015325 | 0.032531 | -0.011683 | 0.030151 | 26.752 | No |
| rs11886418 | 2 | 165102756 | G/C | -0.052678 | 0.010510 | 0.016810 | 0.021030 | 0.040124 | 0.018989 | -0.022147 | 0.016298 | 0.062729 | 0.034216 | -0.013383 | 0.030490 | 25.122 | No |
| rs1016463 | 3 | 8700580 | G/T | 0.054817 | 0.011764 | -0.063201 | 0.023552 | -0.037483 | 0.021278 | 0.046029 | 0.018292 | -0.051641 | 0.037554 | -0.037176 | 0.033816 | 21.713 | No |
| rs1035414 | 5 | 169925795 | G/A | -0.052646 | 0.011424 | 0.049270 | 0.022944 | 0.043476 | 0.021342 | 0.036993 | 0.017565 | -0.020486 | 0.036800 | -0.037702 | 0.033959 | 21.237 | No |
| rs7758037 | 6 | 127205495 | C/G | 0.053414 | 0.010565 | -0.024508 | 0.021231 | -0.018086 | 0.019336 | 0.010753 | 0.016310 | -0.006814 | 0.034652 | -0.008667 | 0.031369 | 25.561 | No |
| rs12705389 | 7 | 106405642 | T/C | 0.058247 | 0.011988 | -0.064819 | 0.024244 | 0.028047 | 0.022163 | 0.003227 | 0.018397 | 0.037260 | 0.038432 | -0.060773 | 0.034940 | 23.608 | No |
| rs2060132 | 9 | 116938911 | C/T | 0.053500 | 0.011653 | -0.060646 | 0.023336 | -0.023784 | 0.021502 | -0.005223 | 0.018111 | 0.011259 | 0.037150 | 0.014737 | 0.034159 | 21.078 | No |
| rs72831345 | 10 | 63518748 | A/G | -0.066081 | 0.014229 | 0.017750 | 0.029085 | 0.032662 | 0.026668 | -0.051740 | 0.021958 | 0.048168 | 0.046547 | 0.059909 | 0.042990 | 21.568 | No |
| rs12801636 | 11 | 65391317 | A/G | -0.060389 | 0.011966 | 0.023074 | 0.024236 | 0.052417 | 0.022506 | 0.015560 | 0.018423 | -0.058775 | 0.038618 | 0.038156 | 0.036006 | 25.469 | No |
| rs2055450 | 11 | 100550417 | T/A | -0.060462 | 0.011496 | 0.017258 | 0.023197 | 0.021957 | 0.021229 | -0.009734 | 0.017747 | -0.013507 | 0.037222 | 0.041178 | 0.034255 | 27.661 | No |
| rs12147588 | 14 | 99068980 | C/T | 0.082514 | 0.016927 | -0.117883 | 0.034480 | -0.037021 | 0.032431 | -0.029466 | 0.025937 | 0.074596 | 0.054772 | -0.014273 | 0.051650 | 23.763 | No |
| rs7497304 | 15 | 91429176 | T/G | 0.051260 | 0.010533 | -0.036906 | 0.021439 | 0.008687 | 0.020264 | -0.016184 | 0.016084 | -0.000454 | 0.034184 | 0.035677 | 0.031935 | 23.684 | No |
| rs36034566 | 17 | 19911649 | C/A | 0.046547 | 0.009943 | -0.036848 | 0.020025 | -0.029467 | 0.018643 | -0.013041 | 0.015306 | 0.017217 | 0.032401 | -0.022634 | 0.029792 | 21.915 | No |
| rs8080754 | 17 | 62377645 | T/C | 0.051458 | 0.010783 | -0.041647 | 0.021533 | -0.029565 | 0.019566 | 0.004716 | 0.016583 | 0.007917 | 0.034926 | -0.016121 | 0.031616 | 22.773 | No |

**Table S731:** Systolic blood pressure → Age at menarche (17 SNPs, 0 at the stricter selection threshold)

| | | | | Exposure | | | | | | Outcome | | | | | | | |
|---|---|---|---|---|---|---|---|---|---|---|---|---|---|---|---|---|---|
| SNP | Chr | Position (bp) | EA/OA | $\hat{\gamma}_o$ | SE | $\hat{\gamma}_f$ | SE | $\hat{\gamma}_m$ | SE | $\hat{\beta}_o$ | SE | $\hat{\beta}_f$ | SE | $\hat{\beta}_m$ | SE | $F$ | Strict |
| rs41275494 | 1 | 11894133 | G/A | -0.101231 | 0.021797 | 0.036685 | 0.044309 | 0.016005 | 0.041133 | 0.005259 | 0.028937 | -0.055495 | 0.057129 | 0.033160 | 0.052783 | 21.569 | No |
| rs2235937 | 1 | 29631909 | G/A | 0.054307 | 0.011856 | -0.054366 | 0.023757 | -0.038325 | 0.022352 | -0.026670 | 0.015685 | 0.014932 | 0.030703 | 0.026505 | 0.028691 | 20.981 | No |
| rs56066659 | 1 | 39353939 | C/T | -0.061712 | 0.012830 | 0.132899 | 0.025980 | -0.018281 | 0.024334 | 0.023501 | 0.016960 | -0.042011 | 0.034094 | -0.008362 | 0.031439 | 23.136 | No |
| rs819909 | 1 | 99762785 | A/G | 0.051200 | 0.009899 | -0.054660 | 0.020094 | -0.038607 | 0.018722 | 0.011543 | 0.013092 | 0.002769 | 0.026121 | -0.028588 | 0.024126 | 26.752 | No |
| rs11886418 | 2 | 165102756 | G/C | -0.052678 | 0.010510 | 0.016810 | 0.021030 | 0.040124 | 0.018989 | -0.036028 | 0.013903 | 0.080366 | 0.027667 | -0.009075 | 0.024643 | 25.122 | No |
| rs1016463 | 3 | 8700580 | G/T | 0.054817 | 0.011764 | -0.063201 | 0.023552 | -0.037483 | 0.021278 | 0.004650 | 0.015630 | -0.003568 | 0.030727 | -0.006069 | 0.027382 | 21.713 | No |
| rs1035414 | 5 | 169925795 | G/A | -0.052646 | 0.011424 | 0.049270 | 0.022944 | 0.043476 | 0.021342 | -0.007403 | 0.015065 | -0.000992 | 0.029947 | 0.014763 | 0.027537 | 21.237 | No |
| rs7758037 | 6 | 127205495 | C/G | 0.053414 | 0.010565 | -0.024508 | 0.021231 | -0.018086 | 0.019336 | -0.015264 | 0.014038 | 0.014617 | 0.027928 | 0.000320 | 0.025115 | 25.561 | No |
| rs12705389 | 7 | 106405642 | T/C | 0.058247 | 0.011988 | -0.064819 | 0.024244 | 0.028047 | 0.022163 | -0.010915 | 0.015778 | 0.005483 | 0.031383 | 0.021886 | 0.028518 | 23.608 | No |
| rs2060132 | 9 | 116938911 | C/T | 0.053500 | 0.011653 | -0.060646 | 0.023336 | -0.023784 | 0.021502 | -0.000145 | 0.015454 | -0.022009 | 0.030241 | 0.022359 | 0.027656 | 21.078 | No |
| rs72831345 | 10 | 63518748 | A/G | -0.066081 | 0.014229 | 0.017750 | 0.029085 | 0.032662 | 0.026668 | -0.031052 | 0.018855 | 0.066850 | 0.037582 | -0.023543 | 0.034239 | 21.568 | No |
| rs12801636 | 11 | 65391317 | A/G | -0.060389 | 0.011966 | 0.023074 | 0.024236 | 0.052417 | 0.022506 | -0.000068 | 0.015886 | 0.018263 | 0.031683 | 0.003911 | 0.029178 | 25.469 | No |
| rs2055450 | 11 | 100550417 | T/A | -0.060462 | 0.011496 | 0.017258 | 0.023197 | 0.021957 | 0.021229 | 0.011247 | 0.015187 | -0.062072 | 0.030383 | 0.046289 | 0.027741 | 27.661 | No |
| rs12147588 | 14 | 99068980 | C/T | 0.082514 | 0.016927 | -0.117883 | 0.034480 | -0.037021 | 0.032431 | -0.032356 | 0.022425 | 0.044774 | 0.045287 | 0.043023 | 0.042206 | 23.763 | No |
| rs7497304 | 15 | 91429176 | T/G | 0.051260 | 0.010533 | -0.036906 | 0.021439 | 0.008687 | 0.020264 | 0.000729 | 0.013826 | 0.006365 | 0.027873 | -0.003946 | 0.026171 | 23.684 | No |
| rs36034566 | 17 | 19911649 | C/A | 0.046547 | 0.009943 | -0.036848 | 0.020025 | -0.029467 | 0.018643 | -0.009938 | 0.013132 | 0.008555 | 0.026334 | 0.016037 | 0.024297 | 21.915 | No |
| rs8080754 | 17 | 62377645 | T/C | 0.051458 | 0.010783 | -0.041647 | 0.021533 | -0.029565 | 0.019566 | 0.002416 | 0.014266 | -0.002845 | 0.028136 | -0.027018 | 0.025304 | 22.773 | No |

**Table S732:** Systolic blood pressure → Asthma (17 SNPs, 0 at the stricter selection threshold)

| | | | | Exposure | | | | | | Outcome | | | | | | | |
|---|---|---|---|---|---|---|---|---|---|---|---|---|---|---|---|---|---|
| SNP | Chr | Position (bp) | EA/OA | $\hat{\gamma}_o$ | SE | $\hat{\gamma}_f$ | SE | $\hat{\gamma}_m$ | SE | $\hat{\beta}_o$ | SE | $\hat{\beta}_f$ | SE | $\hat{\beta}_m$ | SE | $F$ | Strict |
| rs41275494 | 1 | 11894133 | G/A | -0.101231 | 0.021797 | 0.036685 | 0.044309 | 0.016005 | 0.041133 | -0.007732 | 0.008126 | 0.022725 | 0.016370 | -0.010232 | 0.015181 | 21.569 | No |
| rs2235937 | 1 | 29631909 | G/A | 0.054307 | 0.011856 | -0.054366 | 0.023757 | -0.038325 | 0.022352 | 0.003466 | 0.004423 | -0.014740 | 0.008790 | 0.008421 | 0.008264 | 20.981 | No |
| rs56066659 | 1 | 39353939 | C/T | -0.061712 | 0.012830 | 0.132899 | 0.025980 | -0.018281 | 0.024334 | 0.000612 | 0.004779 | -0.006983 | 0.009597 | 0.004681 | 0.008988 | 23.136 | No |
| rs819909 | 1 | 99762785 | A/G | 0.051200 | 0.009899 | -0.054660 | 0.020094 | -0.038607 | 0.018722 | -0.000403 | 0.003687 | -0.002745 | 0.007436 | 0.004775 | 0.006922 | 26.752 | No |
| rs11886418 | 2 | 165102756 | G/C | -0.052678 | 0.010510 | 0.016810 | 0.021030 | 0.040124 | 0.018989 | -0.001667 | 0.003938 | 0.005054 | 0.007796 | -0.002752 | 0.007025 | 25.122 | No |
| rs1016463 | 3 | 8700580 | G/T | 0.054817 | 0.011764 | -0.063201 | 0.023552 | -0.037483 | 0.021278 | 0.000942 | 0.004399 | -0.003683 | 0.008717 | 0.003489 | 0.007863 | 21.713 | No |
| rs1035414 | 5 | 169925795 | G/A | -0.052646 | 0.011424 | 0.049270 | 0.022944 | 0.043476 | 0.021342 | -0.002575 | 0.004258 | 0.001971 | 0.008489 | 0.001626 | 0.007890 | 21.237 | No |
| rs7758037 | 6 | 127205495 | C/G | 0.053414 | 0.010565 | -0.024508 | 0.021231 | -0.018086 | 0.019336 | 0.003591 | 0.003964 | -0.008723 | 0.007869 | 0.003114 | 0.007151 | 25.561 | No |
| rs12705389 | 7 | 106405642 | T/C | 0.058247 | 0.011988 | -0.064819 | 0.024244 | 0.028047 | 0.022163 | 0.002314 | 0.004483 | -0.005730 | 0.008975 | 0.003263 | 0.008191 | 23.608 | No |
| rs2060132 | 9 | 116938911 | C/T | 0.053500 | 0.011653 | -0.060646 | 0.023336 | -0.023784 | 0.021502 | -0.000337 | 0.004367 | -0.003410 | 0.008650 | 0.006274 | 0.007954 | 21.078 | No |
| rs72831345 | 10 | 63518748 | A/G | -0.066081 | 0.014229 | 0.017750 | 0.029085 | 0.032662 | 0.026668 | -0.002518 | 0.005313 | 0.006580 | 0.010775 | -0.003024 | 0.009863 | 21.568 | No |
| rs12801636 | 11 | 65391317 | A/G | -0.060389 | 0.011966 | 0.023074 | 0.024236 | 0.052417 | 0.022506 | 0.004218 | 0.004459 | -0.005603 | 0.008981 | -0.005772 | 0.008332 | 25.469 | No |
| rs2055450 | 11 | 100550417 | T/A | -0.060462 | 0.011496 | 0.017258 | 0.023197 | 0.021957 | 0.021229 | -0.001463 | 0.004306 | 0.010134 | 0.008599 | -0.006311 | 0.007856 | 27.661 | No |
| rs12147588 | 14 | 99068980 | C/T | 0.082514 | 0.016927 | -0.117883 | 0.034480 | -0.037021 | 0.032431 | 0.008690 | 0.006306 | -0.010425 | 0.012761 | -0.005290 | 0.011990 | 23.763 | No |
| rs7497304 | 15 | 91429176 | T/G | 0.051260 | 0.010533 | -0.036906 | 0.021439 | 0.008687 | 0.020264 | -0.006247 | 0.003921 | 0.012064 | 0.007925 | -0.006973 | 0.007484 | 23.684 | No |
| rs36034566 | 17 | 19911649 | C/A | 0.046547 | 0.009943 | -0.036848 | 0.020025 | -0.029467 | 0.018643 | -0.005651 | 0.003702 | 0.011815 | 0.007413 | 0.001308 | 0.006898 | 21.915 | No |
| rs8080754 | 17 | 62377645 | T/C | 0.051458 | 0.010783 | -0.041647 | 0.021533 | -0.029565 | 0.019566 | 0.006646 | 0.004046 | -0.003204 | 0.007992 | -0.005732 | 0.007241 | 22.773 | No |

**Table S733:** Systolic blood pressure → BMI (17 SNPs, 0 at the stricter selection threshold)

| | | | | Exposure | | | | | | Outcome | | | | | | | |
|---|---|---|---|---|---|---|---|---|---|---|---|---|---|---|---|---|---|
| SNP | Chr | Position (bp) | EA/OA | $\hat{\gamma}_o$ | SE | $\hat{\gamma}_f$ | SE | $\hat{\gamma}_m$ | SE | $\hat{\beta}_o$ | SE | $\hat{\beta}_f$ | SE | $\hat{\beta}_m$ | SE | $F$ | Strict |
| rs41275494 | 1 | 11894133 | G/A | -0.101231 | 0.021797 | 0.036685 | 0.044309 | 0.016005 | 0.041133 | -0.005931 | 0.021056 | 0.041308 | 0.042727 | -0.024478 | 0.039630 | 21.569 | No |
| rs2235937 | 1 | 29631909 | G/A | 0.054307 | 0.011856 | -0.054366 | 0.023757 | -0.038325 | 0.022352 | -0.000014 | 0.011495 | -0.011964 | 0.022994 | 0.011874 | 0.021671 | 20.981 | No |
| rs56066659 | 1 | 39353939 | C/T | -0.061712 | 0.012830 | 0.132899 | 0.025980 | -0.018281 | 0.024334 | -0.003841 | 0.012425 | 0.049266 | 0.025133 | -0.027036 | 0.023553 | 23.136 | No |
| rs819909 | 1 | 99762785 | A/G | 0.051200 | 0.009899 | -0.054660 | 0.020094 | -0.038607 | 0.018722 | 0.011437 | 0.009585 | 0.011367 | 0.019433 | -0.026412 | 0.018112 | 26.752 | No |
| rs11886418 | 2 | 165102756 | G/C | -0.052678 | 0.010510 | 0.016810 | 0.021030 | 0.040124 | 0.018989 | 0.019740 | 0.010130 | -0.037221 | 0.020316 | 0.005775 | 0.018366 | 25.122 | No |
| rs1016463 | 3 | 8700580 | G/T | 0.054817 | 0.011764 | -0.063201 | 0.023552 | -0.037483 | 0.021278 | 0.027750 | 0.011352 | -0.001244 | 0.022724 | -0.036074 | 0.020537 | 21.713 | No |
| rs1035414 | 5 | 169925795 | G/A | -0.052646 | 0.011424 | 0.049270 | 0.022944 | 0.043476 | 0.021342 | -0.012367 | 0.011076 | -0.000662 | 0.022233 | 0.021351 | 0.020661 | 21.237 | No |
| rs7758037 | 6 | 127205495 | C/G | 0.053414 | 0.010565 | -0.024508 | 0.021231 | -0.018086 | 0.019336 | 0.009486 | 0.010185 | -0.057688 | 0.020480 | 0.027229 | 0.018671 | 25.561 | No |
| rs12705389 | 7 | 106405642 | T/C | 0.058247 | 0.011988 | -0.064819 | 0.024244 | 0.028047 | 0.022163 | 0.022851 | 0.011575 | -0.062872 | 0.023380 | 0.015905 | 0.021402 | 23.608 | No |
| rs2060132 | 9 | 116938911 | C/T | 0.053500 | 0.011653 | -0.060646 | 0.023336 | -0.023784 | 0.021502 | 0.001265 | 0.011253 | -0.005278 | 0.022519 | 0.005006 | 0.020765 | 21.078 | No |
| rs72831345 | 10 | 63518748 | A/G | -0.066081 | 0.014229 | 0.017750 | 0.029085 | 0.032662 | 0.026668 | -0.001594 | 0.013748 | 0.000868 | 0.028132 | 0.016959 | 0.025815 | 21.568 | No |
| rs12801636 | 11 | 65391317 | A/G | -0.060389 | 0.011966 | 0.023074 | 0.024236 | 0.052417 | 0.022506 | -0.009829 | 0.011593 | 0.016873 | 0.023439 | 0.007824 | 0.021735 | 25.469 | No |
| rs2055450 | 11 | 100550417 | T/A | -0.060462 | 0.011496 | 0.017258 | 0.023197 | 0.021957 | 0.021229 | -0.004847 | 0.011099 | -0.009636 | 0.022412 | 0.024083 | 0.020534 | 27.661 | No |
| rs12147588 | 14 | 99068980 | C/T | 0.082514 | 0.016927 | -0.117883 | 0.034480 | -0.037021 | 0.032431 | 0.014722 | 0.016382 | -0.027194 | 0.033311 | -0.013379 | 0.031348 | 23.763 | No |
| rs7497304 | 15 | 91429176 | T/G | 0.051260 | 0.010533 | -0.036906 | 0.021439 | 0.008687 | 0.020264 | 0.006953 | 0.010201 | -0.039491 | 0.020716 | 0.019718 | 0.019588 | 23.684 | No |
| rs36034566 | 17 | 19911649 | C/A | 0.046547 | 0.009943 | -0.036848 | 0.020025 | -0.029467 | 0.018643 | 0.003413 | 0.009627 | -0.003267 | 0.019372 | 0.000661 | 0.018049 | 21.915 | No |
| rs8080754 | 17 | 62377645 | T/C | 0.051458 | 0.010783 | -0.041647 | 0.021533 | -0.029565 | 0.019566 | -0.003917 | 0.010402 | -0.010026 | 0.020776 | 0.008659 | 0.018902 | 22.773 | No |

**Table S734:** Systolic blood pressure → Cigarettes per day (17 SNPs, 0 at the stricter selection threshold)

| | | | | Exposure | | | | | | Outcome | | | | | | | |
|---|---|---|---|---|---|---|---|---|---|---|---|---|---|---|---|---|---|
| SNP | Chr | Position (bp) | EA/OA | $\hat{\gamma}_o$ | SE | $\hat{\gamma}_f$ | SE | $\hat{\gamma}_m$ | SE | $\hat{\beta}_o$ | SE | $\hat{\beta}_f$ | SE | $\hat{\beta}_m$ | SE | $F$ | Strict |
| rs41275494 | 1 | 11894133 | G/A | -0.101231 | 0.021797 | 0.036685 | 0.044309 | 0.016005 | 0.041133 | -0.043404 | 0.039724 | 0.024914 | 0.081031 | 0.063668 | 0.072664 | 21.569 | No |
| rs2235937 | 1 | 29631909 | G/A | 0.054307 | 0.011856 | -0.054366 | 0.023757 | -0.038325 | 0.022352 | -0.019482 | 0.021342 | 0.017910 | 0.045064 | 0.023225 | 0.041959 | 20.981 | No |
| rs56066659 | 1 | 39353939 | C/T | -0.061712 | 0.012830 | 0.132899 | 0.025980 | -0.018281 | 0.024334 | -0.018450 | 0.023005 | 0.035665 | 0.048677 | 0.013077 | 0.046161 | 23.136 | No |
| rs819909 | 1 | 99762785 | A/G | 0.051200 | 0.009899 | -0.054660 | 0.020094 | -0.038607 | 0.018722 | 0.014729 | 0.017856 | 0.010678 | 0.038541 | -0.030077 | 0.035849 | 26.752 | No |
| rs11886418 | 2 | 165102756 | G/C | -0.052678 | 0.010510 | 0.016810 | 0.021030 | 0.040124 | 0.018989 | -0.018497 | 0.019164 | 0.010460 | 0.039376 | 0.024596 | 0.035719 | 25.122 | No |
| rs1016463 | 3 | 8700580 | G/T | 0.054817 | 0.011764 | -0.063201 | 0.023552 | -0.037483 | 0.021278 | -0.032399 | 0.021388 | 0.051231 | 0.043988 | 0.018941 | 0.040011 | 21.713 | No |
| rs1035414 | 5 | 169925795 | G/A | -0.052646 | 0.011424 | 0.049270 | 0.022944 | 0.043476 | 0.021342 | -0.024157 | 0.020718 | -0.047945 | 0.043957 | 0.086443 | 0.040163 | 21.237 | No |
| rs7758037 | 6 | 127205495 | C/G | 0.053414 | 0.010565 | -0.024508 | 0.021231 | -0.018086 | 0.019336 | -0.004873 | 0.019052 | -0.008170 | 0.039812 | 0.019608 | 0.036299 | 25.561 | No |
| rs12705389 | 7 | 106405642 | T/C | 0.058247 | 0.011988 | -0.064819 | 0.024244 | 0.028047 | 0.022163 | -0.006774 | 0.021566 | 0.054949 | 0.045315 | -0.018273 | 0.041515 | 23.608 | No |
| rs2060132 | 9 | 116938911 | C/T | 0.053500 | 0.011653 | -0.060646 | 0.023336 | -0.023784 | 0.021502 | -0.007117 | 0.021230 | 0.005013 | 0.045249 | 0.002758 | 0.041664 | 21.078 | No |
| rs72831345 | 10 | 63518748 | A/G | -0.066081 | 0.014229 | 0.017750 | 0.029085 | 0.032662 | 0.026668 | -0.011010 | 0.025669 | 0.036484 | 0.054291 | 0.007526 | 0.050413 | 21.568 | No |
| rs12801636 | 11 | 65391317 | A/G | -0.060389 | 0.011966 | 0.023074 | 0.024236 | 0.052417 | 0.022506 | 0.004908 | 0.021537 | -0.006201 | 0.046126 | -0.004644 | 0.043229 | 25.469 | No |
| rs2055450 | 11 | 100550417 | T/A | -0.060462 | 0.011496 | 0.017258 | 0.023197 | 0.021957 | 0.021229 | -0.031279 | 0.021062 | 0.042068 | 0.044302 | 0.013790 | 0.040132 | 27.661 | No |
| rs12147588 | 14 | 99068980 | C/T | 0.082514 | 0.016927 | -0.117883 | 0.034480 | -0.037021 | 0.032431 | 0.025370 | 0.030269 | -0.042819 | 0.064611 | -0.028730 | 0.060877 | 23.763 | No |
| rs7497304 | 15 | 91429176 | T/G | 0.051260 | 0.010533 | -0.036906 | 0.021439 | 0.008687 | 0.020264 | -0.044202 | 0.019099 | 0.087246 | 0.041088 | -0.007070 | 0.038152 | 23.684 | No |
| rs36034566 | 17 | 19911649 | C/A | 0.046547 | 0.009943 | -0.036848 | 0.020025 | -0.029467 | 0.018643 | -0.039061 | 0.017840 | 0.061480 | 0.037685 | 0.013802 | 0.035255 | 21.915 | No |
| rs8080754 | 17 | 62377645 | T/C | 0.051458 | 0.010783 | -0.041647 | 0.021533 | -0.029565 | 0.019566 | 0.019416 | 0.019593 | 0.019415 | 0.041002 | -0.076641 | 0.037578 | 22.773 | No |

**Table S735:** Systolic blood pressure $\rightarrow$ Cognitive performance (17 SNPs, 0 at the stricter selection threshold)

| | | | | Exposure | | | | | | Outcome | | | | | | | |
|---|---|---|---|---|---|---|---|---|---|---|---|---|---|---|---|---|---|
| SNP | Chr | Position (bp) | EA/OA | $\hat{\gamma}_o$ | SE | $\hat{\gamma}_f$ | SE | $\hat{\gamma}_m$ | SE | $\hat{\beta}_o$ | SE | $\hat{\beta}_f$ | SE | $\hat{\beta}_m$ | SE | $F$ | Strict |
| rs41275494 | 1 | 11894133 | G/A | -0.101231 | 0.021797 | 0.036685 | 0.044309 | 0.016005 | 0.041133 | 0.007353 | 0.034166 | -0.014365 | 0.066592 | 0.024602 | 0.062423 | 21.569 | No |
| rs2235937 | 1 | 29631909 | G/A | 0.054307 | 0.011856 | -0.054366 | 0.023757 | -0.038325 | 0.022352 | 0.008030 | 0.018663 | -0.003439 | 0.036569 | -0.028079 | 0.034491 | 20.981 | No |
| rs56066659 | 1 | 39353939 | C/T | -0.061712 | 0.012830 | 0.132899 | 0.025980 | -0.018281 | 0.024334 | -0.037406 | 0.019859 | 0.071656 | 0.039886 | 0.007095 | 0.037661 | 23.136 | No |
| rs819909 | 1 | 99762785 | A/G | 0.051200 | 0.009899 | -0.054660 | 0.020094 | -0.038607 | 0.018722 | -0.013814 | 0.015530 | -0.029140 | 0.030264 | 0.040829 | 0.028483 | 26.752 | No |
| rs11886418 | 2 | 165102756 | G/C | -0.052678 | 0.010510 | 0.016810 | 0.021030 | 0.040124 | 0.018989 | -0.000656 | 0.016398 | -0.009758 | 0.031623 | 0.013068 | 0.028865 | 25.122 | No |
| rs1016463 | 3 | 8700580 | G/T | 0.054817 | 0.011764 | -0.063201 | 0.023552 | -0.037483 | 0.021278 | -0.013566 | 0.018340 | 0.003670 | 0.036630 | 0.007768 | 0.033577 | 21.713 | No |
| rs1035414 | 5 | 169925795 | G/A | -0.052646 | 0.011424 | 0.049270 | 0.022944 | 0.043476 | 0.021342 | 0.023777 | 0.017736 | -0.029226 | 0.035278 | -0.012489 | 0.033134 | 21.237 | No |
| rs7758037 | 6 | 127205495 | C/G | 0.053414 | 0.010565 | -0.024508 | 0.021231 | -0.018086 | 0.019336 | -0.002991 | 0.016386 | 0.018748 | 0.032306 | -0.002174 | 0.029832 | 25.561 | No |
| rs12705389 | 7 | 106405642 | T/C | 0.058247 | 0.011988 | -0.064819 | 0.024244 | 0.028047 | 0.022163 | -0.004934 | 0.018704 | 0.015897 | 0.036794 | 0.004851 | 0.033850 | 23.608 | No |
| rs2060132 | 9 | 116938911 | C/T | 0.053500 | 0.011653 | -0.060646 | 0.023336 | -0.023784 | 0.021502 | 0.027798 | 0.018148 | -0.052923 | 0.035603 | -0.000431 | 0.033186 | 21.078 | No |
| rs72831345 | 10 | 63518748 | A/G | -0.066081 | 0.014229 | 0.017750 | 0.029085 | 0.032662 | 0.026668 | 0.021876 | 0.022177 | -0.046439 | 0.043942 | 0.019539 | 0.039657 | 21.568 | No |
| rs12801636 | 11 | 65391317 | A/G | -0.060389 | 0.011966 | 0.023074 | 0.024236 | 0.052417 | 0.022506 | -0.031678 | 0.018522 | -0.000349 | 0.036436 | 0.052487 | 0.033955 | 25.469 | No |
| rs2055450 | 11 | 100550417 | T/A | -0.060462 | 0.011496 | 0.017258 | 0.023197 | 0.021957 | 0.021229 | 0.027298 | 0.017933 | -0.043039 | 0.035262 | 0.002529 | 0.032357 | 27.661 | No |
| rs12147588 | 14 | 99068980 | C/T | 0.082514 | 0.016927 | -0.117883 | 0.034480 | -0.037021 | 0.032431 | -0.006060 | 0.026765 | -0.046695 | 0.052820 | 0.042004 | 0.050488 | 23.763 | No |
| rs7497304 | 15 | 91429176 | T/G | 0.051260 | 0.010533 | -0.036906 | 0.021439 | 0.008687 | 0.020264 | 0.013192 | 0.016429 | 0.046328 | 0.032878 | -0.060509 | 0.031422 | 23.684 | No |
| rs36034566 | 17 | 19911649 | C/A | 0.046547 | 0.009943 | -0.036848 | 0.020025 | -0.029467 | 0.018643 | 0.005850 | 0.015547 | 0.052473 | 0.030594 | -0.066338 | 0.028607 | 21.915 | No |
| rs8080754 | 17 | 62377645 | T/C | 0.051458 | 0.010783 | -0.041647 | 0.021533 | -0.029565 | 0.019566 | -0.020714 | 0.016867 | 0.016306 | 0.032891 | 0.026683 | 0.030017 | 22.773 | No |

**Table S736:** Systolic blood pressure $\rightarrow$ Depressive symptoms (17 SNPs, 0 at the stricter selection threshold)

| | | | | Exposure | | | | | | Outcome | | | | | | | |
|---|---|---|---|---|---|---|---|---|---|---|---|---|---|---|---|---|---|
| SNP | Chr | Position (bp) | EA/OA | $\hat{\gamma}_o$ | SE | $\hat{\gamma}_f$ | SE | $\hat{\gamma}_m$ | SE | $\hat{\beta}_o$ | SE | $\hat{\beta}_f$ | SE | $\hat{\beta}_m$ | SE | $F$ | Strict |
| rs41275494 | 1 | 11894133 | G/A | -0.101231 | 0.021797 | 0.036685 | 0.044309 | 0.016005 | 0.041133 | 0.017211 | 0.022645 | 0.088453 | 0.045366 | -0.124905 | 0.042085 | 21.569 | No |
| rs2235937 | 1 | 29631909 | G/A | 0.054307 | 0.011856 | -0.054366 | 0.023757 | -0.038325 | 0.022352 | 0.010079 | 0.012316 | -0.004876 | 0.024458 | -0.013294 | 0.022970 | 20.981 | No |
| rs56066659 | 1 | 39353939 | C/T | -0.061712 | 0.012830 | 0.132899 | 0.025980 | -0.018281 | 0.024334 | 0.025860 | 0.013303 | -0.039826 | 0.026661 | -0.003329 | 0.024918 | 23.136 | No |
| rs819909 | 1 | 99762785 | A/G | 0.051200 | 0.009899 | -0.054660 | 0.020094 | -0.038607 | 0.018722 | -0.007639 | 0.010279 | 0.020257 | 0.020692 | -0.003243 | 0.019250 | 26.752 | No |
| rs11886418 | 2 | 165102756 | G/C | -0.052678 | 0.010510 | 0.016810 | 0.021030 | 0.040124 | 0.018989 | 0.006918 | 0.010936 | 0.008985 | 0.021710 | -0.028657 | 0.019556 | 25.122 | No |
| rs1016463 | 3 | 8700580 | G/T | 0.054817 | 0.011764 | -0.063201 | 0.023552 | -0.037483 | 0.021278 | 0.014779 | 0.012246 | -0.018616 | 0.024220 | -0.020459 | 0.021851 | 21.713 | No |
| rs1035414 | 5 | 169925795 | G/A | -0.052646 | 0.011424 | 0.049270 | 0.022944 | 0.043476 | 0.021342 | -0.012751 | 0.011838 | -0.010054 | 0.023687 | 0.032929 | 0.022021 | 21.237 | No |
| rs7758037 | 6 | 127205495 | C/G | 0.053414 | 0.010565 | -0.024508 | 0.021231 | -0.018086 | 0.019336 | 0.015563 | 0.011026 | -0.069246 | 0.021900 | 0.029189 | 0.019866 | 25.561 | No |
| rs12705389 | 7 | 106405642 | T/C | 0.058247 | 0.011988 | -0.064819 | 0.024244 | 0.028047 | 0.022163 | -0.003204 | 0.012451 | -0.021660 | 0.024864 | 0.019861 | 0.022705 | 23.608 | No |
| rs2060132 | 9 | 116938911 | C/T | 0.053500 | 0.011653 | -0.060646 | 0.023336 | -0.023784 | 0.021502 | 0.012481 | 0.012139 | 0.001902 | 0.024039 | -0.025502 | 0.022090 | 21.078 | No |
| rs72831345 | 10 | 63518748 | A/G | -0.066081 | 0.014229 | 0.017750 | 0.029085 | 0.032662 | 0.026668 | -0.013805 | 0.014769 | 0.009196 | 0.029960 | 0.026417 | 0.027472 | 21.568 | No |
| rs12801636 | 11 | 65391317 | A/G | -0.060389 | 0.011966 | 0.023074 | 0.024236 | 0.052417 | 0.022506 | -0.004939 | 0.012364 | -0.007059 | 0.024884 | 0.020536 | 0.023055 | 25.469 | No |
| rs2055450 | 11 | 100550417 | T/A | -0.060462 | 0.011496 | 0.017258 | 0.023197 | 0.021957 | 0.021229 | -0.014151 | 0.011977 | 0.052242 | 0.023920 | -0.022410 | 0.021847 | 27.661 | No |
| rs12147588 | 14 | 99068980 | C/T | 0.082514 | 0.016927 | -0.117883 | 0.034480 | -0.037021 | 0.032431 | -0.005071 | 0.017531 | -0.069037 | 0.035501 | 0.074306 | 0.033290 | 23.763 | No |
| rs7497304 | 15 | 91429176 | T/G | 0.051260 | 0.010533 | -0.036906 | 0.021439 | 0.008687 | 0.020264 | 0.000379 | 0.010876 | -0.019290 | 0.022033 | 0.010709 | 0.020748 | 23.684 | No |
| rs36034566 | 17 | 19911649 | C/A | 0.046547 | 0.009943 | -0.036848 | 0.020025 | -0.029467 | 0.018643 | -0.003524 | 0.010294 | -0.004261 | 0.020619 | 0.020821 | 0.019173 | 21.915 | No |
| rs8080754 | 17 | 62377645 | T/C | 0.051458 | 0.010783 | -0.041647 | 0.021533 | -0.029565 | 0.019566 | 0.009613 | 0.011247 | -0.008239 | 0.022207 | -0.016863 | 0.020124 | 22.773 | No |

**Table S737:** Systolic blood pressure → Diastolic blood pressure (17 SNPs, 0 at the stricter selection threshold)

| | | | | Exposure | | | | | | Outcome | | | | | | | |
|---|---|---|---|---|---|---|---|---|---|---|---|---|---|---|---|---|---|
| SNP | Chr | Position (bp) | EA/OA | $\hat{\gamma}_o$ | SE | $\hat{\gamma}_f$ | SE | $\hat{\gamma}_m$ | SE | $\hat{\beta}_o$ | SE | $\hat{\beta}_f$ | SE | $\hat{\beta}_m$ | SE | $F$ | Strict |
| rs41275494 | 1 | 11894133 | G/A | -0.101231 | 0.021797 | 0.036685 | 0.044309 | 0.016005 | 0.041133 | -0.091046 | 0.021799 | 0.045378 | 0.044416 | 0.000788 | 0.041265 | 21.569 | No |
| rs2235937 | 1 | 29631909 | G/A | 0.054307 | 0.011856 | -0.054366 | 0.023757 | -0.038325 | 0.022352 | 0.031063 | 0.011857 | -0.026228 | 0.023821 | -0.027004 | 0.022418 | 20.981 | No |
| rs56066659 | 1 | 39353939 | C/T | -0.061712 | 0.012830 | 0.132899 | 0.025980 | -0.018281 | 0.024334 | -0.040128 | 0.012830 | 0.130066 | 0.026062 | -0.052752 | 0.024416 | 23.136 | No |
| rs819909 | 1 | 99762785 | A/G | 0.051200 | 0.009899 | -0.054660 | 0.020094 | -0.038607 | 0.018722 | 0.035485 | 0.009895 | -0.041194 | 0.020148 | -0.015725 | 0.018782 | 26.752 | No |
| rs11886418 | 2 | 165102756 | G/C | -0.052678 | 0.010510 | 0.016810 | 0.021030 | 0.040124 | 0.018989 | -0.034117 | 0.010505 | -0.014056 | 0.021085 | 0.042045 | 0.019047 | 25.122 | No |
| rs1016463 | 3 | 8700580 | G/T | 0.054817 | 0.011764 | -0.063201 | 0.023552 | -0.037483 | 0.021278 | 0.040735 | 0.011761 | -0.044889 | 0.023615 | -0.023320 | 0.021344 | 21.713 | No |
| rs1035414 | 5 | 169925795 | G/A | -0.052646 | 0.011424 | 0.049270 | 0.022944 | 0.043476 | 0.021342 | -0.041750 | 0.011425 | 0.034544 | 0.023012 | 0.040624 | 0.021412 | 21.237 | No |
| rs7758037 | 6 | 127205495 | C/G | 0.053414 | 0.010565 | -0.024508 | 0.021231 | -0.018086 | 0.019336 | 0.049795 | 0.010564 | -0.039127 | 0.021292 | 0.004248 | 0.019396 | 25.561 | No |
| rs12705389 | 7 | 106405642 | T/C | 0.058247 | 0.011988 | -0.064819 | 0.024244 | 0.028047 | 0.022163 | 0.011977 | 0.011982 | -0.058223 | 0.024307 | 0.028659 | 0.022230 | 23.608 | No |
| rs2060132 | 9 | 116938911 | C/T | 0.053500 | 0.011653 | -0.060646 | 0.023336 | -0.023784 | 0.021502 | 0.025444 | 0.011654 | -0.031034 | 0.023408 | -0.009805 | 0.021575 | 21.078 | No |
| rs72831345 | 10 | 63518748 | A/G | -0.066081 | 0.014229 | 0.017750 | 0.029085 | 0.032662 | 0.026668 | -0.065050 | 0.014213 | 0.020475 | 0.029155 | 0.020493 | 0.026747 | 21.568 | No |
| rs12801636 | 11 | 65391317 | A/G | -0.060389 | 0.011966 | 0.023074 | 0.024236 | 0.052417 | 0.022506 | -0.047905 | 0.011965 | 0.015472 | 0.024298 | 0.030575 | 0.022572 | 25.469 | No |
| rs2055450 | 11 | 100550417 | T/A | -0.060462 | 0.011496 | 0.017258 | 0.023197 | 0.021957 | 0.021229 | -0.051093 | 0.011489 | 0.020329 | 0.023255 | 0.001407 | 0.021291 | 27.661 | No |
| rs12147588 | 14 | 99068980 | C/T | 0.082514 | 0.016927 | -0.117883 | 0.034480 | -0.037021 | 0.032431 | 0.055073 | 0.016915 | -0.108965 | 0.034613 | 0.002692 | 0.032545 | 23.763 | No |
| rs7497304 | 15 | 91429176 | T/G | 0.051260 | 0.010533 | -0.036906 | 0.021439 | 0.008687 | 0.020264 | 0.054265 | 0.010530 | -0.049505 | 0.021507 | 0.010984 | 0.020326 | 23.684 | No |
| rs36034566 | 17 | 19911649 | C/A | 0.046547 | 0.009943 | -0.036848 | 0.020025 | -0.029467 | 0.018643 | 0.042367 | 0.009945 | -0.034361 | 0.020076 | -0.033248 | 0.018694 | 21.915 | No |
| rs8080754 | 17 | 62377645 | T/C | 0.051458 | 0.010783 | -0.041647 | 0.021533 | -0.029565 | 0.019566 | 0.043015 | 0.010777 | -0.047642 | 0.021591 | -0.012398 | 0.019628 | 22.773 | No |

**Table S738:** Systolic blood pressure → Drinks per week (17 SNPs, 0 at the stricter selection threshold)

| | | | | Exposure | | | | | | Outcome | | | | | | | |
|---|---|---|---|---|---|---|---|---|---|---|---|---|---|---|---|---|---|
| SNP | Chr | Position (bp) | EA/OA | $\hat{\gamma}_o$ | SE | $\hat{\gamma}_f$ | SE | $\hat{\gamma}_m$ | SE | $\hat{\beta}_o$ | SE | $\hat{\beta}_f$ | SE | $\hat{\beta}_m$ | SE | $F$ | Strict |
| rs41275494 | 1 | 11894133 | G/A | -0.101231 | 0.021797 | 0.036685 | 0.044309 | 0.016005 | 0.041133 | -0.018770 | 0.039092 | 0.106170 | 0.080853 | -0.044591 | 0.074809 | 21.569 | No |
| rs2235937 | 1 | 29631909 | G/A | 0.054307 | 0.011856 | -0.054366 | 0.023757 | -0.038325 | 0.022352 | -0.015513 | 0.020952 | 0.002935 | 0.041461 | 0.022461 | 0.039481 | 20.981 | No |
| rs56066659 | 1 | 39353939 | C/T | -0.061712 | 0.012830 | 0.132899 | 0.025980 | -0.018281 | 0.024334 | 0.036830 | 0.022360 | -0.052773 | 0.044921 | -0.017631 | 0.041611 | 23.136 | No |
| rs819909 | 1 | 99762785 | A/G | 0.051200 | 0.009899 | -0.054660 | 0.020094 | -0.038607 | 0.018722 | 0.023710 | 0.017436 | -0.057558 | 0.035839 | -0.000339 | 0.033354 | 26.752 | No |
| rs11886418 | 2 | 165102756 | G/C | -0.052678 | 0.010510 | 0.016810 | 0.021030 | 0.040124 | 0.018989 | 0.023592 | 0.018600 | -0.039617 | 0.036690 | -0.016411 | 0.033088 | 25.122 | No |
| rs1016463 | 3 | 8700580 | G/T | 0.054817 | 0.011764 | -0.063201 | 0.023552 | -0.037483 | 0.021278 | 0.008326 | 0.020738 | -0.070205 | 0.042175 | 0.062673 | 0.038211 | 21.713 | No |
| rs1035414 | 5 | 169925795 | G/A | -0.052646 | 0.011424 | 0.049270 | 0.022944 | 0.043476 | 0.021342 | 0.000831 | 0.020134 | 0.026609 | 0.039982 | -0.045266 | 0.037139 | 21.237 | No |
| rs7758037 | 6 | 127205495 | C/G | 0.053414 | 0.010565 | -0.024508 | 0.021231 | -0.018086 | 0.019336 | -0.020146 | 0.018706 | 0.048329 | 0.037768 | 0.001973 | 0.034319 | 25.561 | No |
| rs12705389 | 7 | 106405642 | T/C | 0.058247 | 0.011988 | -0.064819 | 0.024244 | 0.028047 | 0.022163 | 0.020928 | 0.021161 | 0.014849 | 0.041930 | -0.044684 | 0.038379 | 23.608 | No |
| rs2060132 | 9 | 116938911 | C/T | 0.053500 | 0.011653 | -0.060646 | 0.023336 | -0.023784 | 0.021502 | -0.009108 | 0.020637 | 0.017357 | 0.040137 | -0.018433 | 0.037253 | 21.078 | No |
| rs72831345 | 10 | 63518748 | A/G | -0.066081 | 0.014229 | 0.017750 | 0.029085 | 0.032662 | 0.026668 | 0.080320 | 0.025110 | -0.096945 | 0.051462 | -0.048382 | 0.046928 | 21.568 | No |
| rs12801636 | 11 | 65391317 | A/G | -0.060389 | 0.011966 | 0.023074 | 0.024236 | 0.052417 | 0.022506 | 0.007614 | 0.020980 | 0.016951 | 0.042777 | -0.015689 | 0.040013 | 25.469 | No |
| rs2055450 | 11 | 100550417 | T/A | -0.060462 | 0.011496 | 0.017258 | 0.023197 | 0.021957 | 0.021229 | -0.022225 | 0.020245 | 0.016458 | 0.040460 | 0.028168 | 0.037050 | 27.661 | No |
| rs12147588 | 14 | 99068980 | C/T | 0.082514 | 0.016927 | -0.117883 | 0.034480 | -0.037021 | 0.032431 | -0.020855 | 0.029798 | 0.080753 | 0.060708 | -0.031064 | 0.057265 | 23.763 | No |
| rs7497304 | 15 | 91429176 | T/G | 0.051260 | 0.010533 | -0.036906 | 0.021439 | 0.008687 | 0.020264 | -0.003426 | 0.018479 | 0.003929 | 0.038130 | -0.000772 | 0.036093 | 23.684 | No |
| rs36034566 | 17 | 19911649 | C/A | 0.046547 | 0.009943 | -0.036848 | 0.020025 | -0.029467 | 0.018643 | 0.007645 | 0.017442 | -0.054404 | 0.034979 | 0.031339 | 0.032514 | 21.915 | No |
| rs8080754 | 17 | 62377645 | T/C | 0.051458 | 0.010783 | -0.041647 | 0.021533 | -0.029565 | 0.019566 | -0.017684 | 0.019151 | 0.052534 | 0.038577 | -0.013425 | 0.034898 | 22.773 | No |

**Table S739:** Systolic blood pressure → Eczema (17 SNPs, 0 at the stricter selection threshold)

| | | | | Exposure | | | | | | Outcome | | | | | | | |
|---|---|---|---|---|---|---|---|---|---|---|---|---|---|---|---|---|---|
| SNP | Chr | Position (bp) | EA/OA | $\hat{\gamma}_o$ | SE | $\hat{\gamma}_f$ | SE | $\hat{\gamma}_m$ | SE | $\hat{\beta}_o$ | SE | $\hat{\beta}_f$ | SE | $\hat{\beta}_m$ | SE | $F$ | Strict |
| rs41275494 | 1 | 11894133 | G/A | -0.101231 | 0.021797 | 0.036685 | 0.044309 | 0.016005 | 0.041133 | 0.002787 | 0.004029 | -0.000051 | 0.008060 | -0.005214 | 0.007514 | 21.569 | No |
| rs2235937 | 1 | 29631909 | G/A | 0.054307 | 0.011856 | -0.054366 | 0.023757 | -0.038325 | 0.022352 | 0.000314 | 0.002191 | 0.000416 | 0.004359 | 0.001005 | 0.004098 | 20.981 | No |
| rs56066659 | 1 | 39353939 | C/T | -0.061712 | 0.012830 | 0.132899 | 0.025980 | -0.018281 | 0.024334 | 0.001195 | 0.002375 | -0.000824 | 0.004757 | -0.001781 | 0.004456 | 23.136 | No |
| rs819909 | 1 | 99762785 | A/G | 0.051200 | 0.009899 | -0.054660 | 0.020094 | -0.038607 | 0.018722 | -0.001450 | 0.001831 | -0.000930 | 0.003686 | 0.002836 | 0.003420 | 26.752 | No |
| rs11886418 | 2 | 165102756 | G/C | -0.052678 | 0.010510 | 0.016810 | 0.021030 | 0.040124 | 0.018989 | 0.001735 | 0.001962 | -0.001592 | 0.003876 | -0.001062 | 0.003479 | 25.122 | No |
| rs1016463 | 3 | 8700580 | G/T | 0.054817 | 0.011764 | -0.063201 | 0.023552 | -0.037483 | 0.021278 | -0.001303 | 0.002189 | -0.001076 | 0.004313 | 0.004470 | 0.003887 | 21.713 | No |
| rs1035414 | 5 | 169925795 | G/A | -0.052646 | 0.011424 | 0.049270 | 0.022944 | 0.043476 | 0.021342 | 0.001521 | 0.002116 | 0.001099 | 0.004224 | -0.003063 | 0.003911 | 21.237 | No |
| rs7758037 | 6 | 127205495 | C/G | 0.053414 | 0.010565 | -0.024508 | 0.021231 | -0.018086 | 0.019336 | -0.001832 | 0.001973 | 0.005608 | 0.003903 | -0.002375 | 0.003537 | 25.561 | No |
| rs12705389 | 7 | 106405642 | T/C | 0.058247 | 0.011988 | -0.064819 | 0.024244 | 0.028047 | 0.022163 | -0.000159 | 0.002228 | -0.000078 | 0.004451 | 0.001065 | 0.004065 | 23.608 | No |
| rs2060132 | 9 | 116938911 | C/T | 0.053500 | 0.011653 | -0.060646 | 0.023336 | -0.023784 | 0.021502 | 0.001953 | 0.002179 | -0.004909 | 0.004312 | 0.000152 | 0.003956 | 21.078 | No |
| rs72831345 | 10 | 63518748 | A/G | -0.066081 | 0.014229 | 0.017750 | 0.029085 | 0.032662 | 0.026668 | -0.000577 | 0.002636 | 0.011245 | 0.005379 | -0.010188 | 0.004930 | 21.568 | No |
| rs12801636 | 11 | 65391317 | A/G | -0.060389 | 0.011966 | 0.023074 | 0.024236 | 0.052417 | 0.022506 | 0.001120 | 0.002211 | -0.003696 | 0.004447 | 0.001302 | 0.004120 | 25.469 | No |
| rs2055450 | 11 | 100550417 | T/A | -0.060462 | 0.011496 | 0.017258 | 0.023197 | 0.021957 | 0.021229 | 0.003003 | 0.002144 | -0.003831 | 0.004281 | -0.002464 | 0.003909 | 27.661 | No |
| rs12147588 | 14 | 99068980 | C/T | 0.082514 | 0.016927 | -0.117883 | 0.034480 | -0.037021 | 0.032431 | -0.004112 | 0.003118 | 0.001185 | 0.006327 | 0.006809 | 0.005940 | 23.763 | No |
| rs7497304 | 15 | 91429176 | T/G | 0.051260 | 0.010533 | -0.036906 | 0.021439 | 0.008687 | 0.020264 | -0.000863 | 0.001946 | -0.000728 | 0.003931 | 0.002350 | 0.003706 | 23.684 | No |
| rs36034566 | 17 | 19911649 | C/A | 0.046547 | 0.009943 | -0.036848 | 0.020025 | -0.029467 | 0.018643 | 0.001870 | 0.001839 | -0.007480 | 0.003667 | 0.004036 | 0.003410 | 21.915 | No |
| rs8080754 | 17 | 62377645 | T/C | 0.051458 | 0.010783 | -0.041647 | 0.021533 | -0.029565 | 0.019566 | -0.001031 | 0.002014 | -0.003320 | 0.003965 | 0.005055 | 0.003585 | 22.773 | No |

**Table S740:** Systolic blood pressure → Educational attainment (17 SNPs, 0 at the stricter selection threshold)

| | | | | Exposure | | | | | | Outcome | | | | | | | |
|---|---|---|---|---|---|---|---|---|---|---|---|---|---|---|---|---|---|
| SNP | Chr | Position (bp) | EA/OA | $\hat{\gamma}_o$ | SE | $\hat{\gamma}_f$ | SE | $\hat{\gamma}_m$ | SE | $\hat{\beta}_o$ | SE | $\hat{\beta}_f$ | SE | $\hat{\beta}_m$ | SE | $F$ | Strict |
| rs41275494 | 1 | 11894133 | G/A | -0.101231 | 0.021797 | 0.036685 | 0.044309 | 0.016005 | 0.041133 | 0.002250 | 0.019943 | 0.058850 | 0.040097 | -0.058905 | 0.037333 | 21.569 | No |
| rs2235937 | 1 | 29631909 | G/A | 0.054307 | 0.011856 | -0.054366 | 0.023757 | -0.038325 | 0.022352 | -0.000801 | 0.010909 | -0.004578 | 0.021562 | -0.007447 | 0.020342 | 20.981 | No |
| rs56066659 | 1 | 39353939 | C/T | -0.061712 | 0.012830 | 0.132899 | 0.025980 | -0.018281 | 0.024334 | -0.005166 | 0.011803 | -0.004078 | 0.023582 | 0.013596 | 0.022133 | 23.136 | No |
| rs819909 | 1 | 99762785 | A/G | 0.051200 | 0.009899 | -0.054660 | 0.020094 | -0.038607 | 0.018722 | -0.003538 | 0.009100 | -0.006689 | 0.018216 | 0.003620 | 0.016995 | 26.752 | No |
| rs11886418 | 2 | 165102756 | G/C | -0.052678 | 0.010510 | 0.016810 | 0.021030 | 0.040124 | 0.018989 | -0.003342 | 0.009564 | 0.003582 | 0.019044 | -0.004819 | 0.017245 | 25.122 | No |
| rs1016463 | 3 | 8700580 | G/T | 0.054817 | 0.011764 | -0.063201 | 0.023552 | -0.037483 | 0.021278 | 0.002568 | 0.010721 | -0.011699 | 0.021287 | -0.000137 | 0.019300 | 21.713 | No |
| rs1035414 | 5 | 169925795 | G/A | -0.052646 | 0.011424 | 0.049270 | 0.022944 | 0.043476 | 0.021342 | 0.007662 | 0.010516 | -0.043259 | 0.020827 | 0.035411 | 0.019391 | 21.237 | No |
| rs7758037 | 6 | 127205495 | C/G | 0.053414 | 0.010565 | -0.024508 | 0.021231 | -0.018086 | 0.019336 | 0.022048 | 0.009600 | -0.012366 | 0.019175 | -0.022453 | 0.017525 | 25.561 | No |
| rs12705389 | 7 | 106405642 | T/C | 0.058247 | 0.011988 | -0.064819 | 0.024244 | 0.028047 | 0.022163 | -0.011322 | 0.010947 | 0.040541 | 0.021914 | -0.026245 | 0.020074 | 23.608 | No |
| rs2060132 | 9 | 116938911 | C/T | 0.053500 | 0.011653 | -0.060646 | 0.023336 | -0.023784 | 0.021502 | -0.010260 | 0.010629 | 0.007166 | 0.021090 | 0.020237 | 0.019481 | 21.078 | No |
| rs72831345 | 10 | 63518748 | A/G | -0.066081 | 0.014229 | 0.017750 | 0.029085 | 0.032662 | 0.026668 | 0.010796 | 0.013018 | 0.018663 | 0.026386 | -0.025578 | 0.024278 | 21.568 | No |
| rs12801636 | 11 | 65391317 | A/G | -0.060389 | 0.011966 | 0.023074 | 0.024236 | 0.052417 | 0.022506 | 0.003249 | 0.011017 | -0.002644 | 0.022036 | -0.003012 | 0.020456 | 25.469 | No |
| rs2055450 | 11 | 100550417 | T/A | -0.060462 | 0.011496 | 0.017258 | 0.023197 | 0.021957 | 0.021229 | -0.001789 | 0.010482 | -0.023790 | 0.020970 | 0.036939 | 0.019243 | 27.661 | No |
| rs12147588 | 14 | 99068980 | C/T | 0.082514 | 0.016927 | -0.117883 | 0.034480 | -0.037021 | 0.032431 | -0.004413 | 0.015548 | 0.030199 | 0.031266 | -0.025196 | 0.029472 | 23.763 | No |
| rs7497304 | 15 | 91429176 | T/G | 0.051260 | 0.010533 | -0.036906 | 0.021439 | 0.008687 | 0.020264 | -0.009356 | 0.009704 | 0.030459 | 0.019474 | -0.019494 | 0.018439 | 23.684 | No |
| rs36034566 | 17 | 19911649 | C/A | 0.046547 | 0.009943 | -0.036848 | 0.020025 | -0.029467 | 0.018643 | -0.005690 | 0.009138 | -0.017480 | 0.018157 | 0.001581 | 0.016942 | 21.915 | No |
| rs8080754 | 17 | 62377645 | T/C | 0.051458 | 0.010783 | -0.041647 | 0.021533 | -0.029565 | 0.019566 | -0.015629 | 0.009805 | 0.034045 | 0.019448 | -0.000332 | 0.017748 | 22.773 | No |

**Table S741:** Systolic blood pressure → Ever smoked (17 SNPs, 0 at the stricter selection threshold)

| | | | | Exposure | | | | | | Outcome | | | | | | | |
|---|---|---|---|---|---|---|---|---|---|---|---|---|---|---|---|---|---|
| SNP | Chr | Position (bp) | EA/OA | $\hat{\gamma}_o$ | SE | $\hat{\gamma}_f$ | SE | $\hat{\gamma}_m$ | SE | $\hat{\beta}_o$ | SE | $\hat{\beta}_f$ | SE | $\hat{\beta}_m$ | SE | $F$ | Strict |
| rs41275494 | 1 | 11894133 | G/A | -0.101231 | 0.021797 | 0.036685 | 0.044309 | 0.016005 | 0.041133 | -0.003758 | 0.010726 | 0.000049 | 0.021855 | 0.004630 | 0.020240 | 21.569 | No |
| rs2235937 | 1 | 29631909 | G/A | 0.054307 | 0.011856 | -0.054366 | 0.023757 | -0.038325 | 0.022352 | -0.005331 | 0.005839 | -0.006021 | 0.011730 | 0.015143 | 0.011038 | 20.981 | No |
| rs56066659 | 1 | 39353939 | C/T | -0.061712 | 0.012830 | 0.132899 | 0.025980 | -0.018281 | 0.024334 | 0.002576 | 0.006309 | 0.009450 | 0.012812 | -0.010640 | 0.012008 | 23.136 | No |
| rs819909 | 1 | 99762785 | A/G | 0.051200 | 0.009899 | -0.054660 | 0.020094 | -0.038607 | 0.018722 | 0.004454 | 0.004865 | -0.020695 | 0.009915 | 0.012067 | 0.009238 | 26.752 | No |
| rs11886418 | 2 | 165102756 | G/C | -0.052678 | 0.010510 | 0.016810 | 0.021030 | 0.040124 | 0.018989 | -0.007387 | 0.005172 | 0.002829 | 0.010377 | 0.011803 | 0.009366 | 25.122 | No |
| rs1016463 | 3 | 8700580 | G/T | 0.054817 | 0.011764 | -0.063201 | 0.023552 | -0.037483 | 0.021278 | 0.003416 | 0.005783 | -0.011162 | 0.011604 | 0.003411 | 0.010475 | 21.713 | No |
| rs1035414 | 5 | 169925795 | G/A | -0.052646 | 0.011424 | 0.049270 | 0.022944 | 0.043476 | 0.021342 | -0.009098 | 0.005623 | 0.020722 | 0.011345 | -0.002538 | 0.010546 | 21.237 | No |
| rs7758037 | 6 | 127205495 | C/G | 0.053414 | 0.010565 | -0.024508 | 0.021231 | -0.018086 | 0.019336 | -0.007355 | 0.005202 | 0.002717 | 0.010461 | 0.012852 | 0.009522 | 25.561 | No |
| rs12705389 | 7 | 106405642 | T/C | 0.058247 | 0.011988 | -0.064819 | 0.024244 | 0.028047 | 0.022163 | 0.001156 | 0.005896 | -0.003492 | 0.011942 | 0.006092 | 0.010922 | 23.608 | No |
| rs2060132 | 9 | 116938911 | C/T | 0.053500 | 0.011653 | -0.060646 | 0.023336 | -0.023784 | 0.021502 | 0.011146 | 0.005736 | -0.012611 | 0.011506 | -0.006450 | 0.010595 | 21.078 | No |
| rs72831345 | 10 | 63518748 | A/G | -0.066081 | 0.014229 | 0.017750 | 0.029085 | 0.032662 | 0.026668 | -0.001637 | 0.006996 | -0.018561 | 0.014343 | 0.019826 | 0.013145 | 21.568 | No |
| rs12801636 | 11 | 65391317 | A/G | -0.060389 | 0.011966 | 0.023074 | 0.024236 | 0.052417 | 0.022506 | 0.003836 | 0.005886 | -0.004290 | 0.011947 | -0.009651 | 0.011074 | 25.469 | No |
| rs2055450 | 11 | 100550417 | T/A | -0.060462 | 0.011496 | 0.017258 | 0.023197 | 0.021957 | 0.021229 | -0.002733 | 0.005659 | -0.005871 | 0.011459 | 0.008533 | 0.010484 | 27.661 | No |
| rs12147588 | 14 | 99068980 | C/T | 0.082514 | 0.016927 | -0.117883 | 0.034480 | -0.037021 | 0.032431 | -0.006019 | 0.008320 | -0.006237 | 0.016997 | 0.016856 | 0.015979 | 23.763 | No |
| rs7497304 | 15 | 91429176 | T/G | 0.051260 | 0.010533 | -0.036906 | 0.021439 | 0.008687 | 0.020264 | -0.001276 | 0.005176 | -0.005234 | 0.010562 | -0.001628 | 0.009972 | 23.684 | No |
| rs36034566 | 17 | 19911649 | C/A | 0.046547 | 0.009943 | -0.036848 | 0.020025 | -0.029467 | 0.018643 | -0.005575 | 0.004888 | 0.009596 | 0.009891 | 0.002666 | 0.009206 | 21.915 | No |
| rs8080754 | 17 | 62377645 | T/C | 0.051458 | 0.010783 | -0.041647 | 0.021533 | -0.029565 | 0.019566 | -0.003172 | 0.005309 | -0.012617 | 0.010615 | 0.019442 | 0.009641 | 22.773 | No |

**Table S742:** Systolic blood pressure → Ever used cannabis (17 SNPs, 0 at the stricter selection threshold)

| | | | | Exposure | | | | | | Outcome | | | | | | | |
|---|---|---|---|---|---|---|---|---|---|---|---|---|---|---|---|---|---|
| SNP | Chr | Position (bp) | EA/OA | $\hat{\gamma}_o$ | SE | $\hat{\gamma}_f$ | SE | $\hat{\gamma}_m$ | SE | $\hat{\beta}_o$ | SE | $\hat{\beta}_f$ | SE | $\hat{\beta}_m$ | SE | $F$ | Strict |
| rs41275494 | 1 | 11894133 | G/A | -0.101231 | 0.021797 | 0.036685 | 0.044309 | 0.016005 | 0.041133 | 0.014987 | 0.015242 | 0.008475 | 0.031688 | -0.041152 | 0.029327 | 21.569 | No |
| rs2235937 | 1 | 29631909 | G/A | 0.054307 | 0.011856 | -0.054366 | 0.023757 | -0.038325 | 0.022352 | -0.011970 | 0.008176 | 0.035869 | 0.016235 | -0.018225 | 0.015459 | 20.981 | No |
| rs56066659 | 1 | 39353939 | C/T | -0.061712 | 0.012830 | 0.132899 | 0.025980 | -0.018281 | 0.024334 | 0.001745 | 0.008731 | 0.004477 | 0.017607 | -0.004963 | 0.016304 | 23.136 | No |
| rs819909 | 1 | 99762785 | A/G | 0.051200 | 0.009899 | -0.054660 | 0.020094 | -0.038607 | 0.018722 | 0.000592 | 0.006806 | -0.027874 | 0.014032 | 0.028805 | 0.013069 | 26.752 | No |
| rs11886418 | 2 | 165102756 | G/C | -0.052678 | 0.010510 | 0.016810 | 0.021030 | 0.040124 | 0.018989 | 0.000904 | 0.007256 | 0.001923 | 0.014363 | -0.006254 | 0.012963 | 25.122 | No |
| rs1016463 | 3 | 8700580 | G/T | 0.054817 | 0.011764 | -0.063201 | 0.023552 | -0.037483 | 0.021278 | 0.004860 | 0.008091 | -0.011385 | 0.016535 | 0.003142 | 0.014971 | 21.713 | No |
| rs1035414 | 5 | 169925795 | G/A | -0.052646 | 0.011424 | 0.049270 | 0.022944 | 0.043476 | 0.021342 | -0.009473 | 0.007853 | 0.052096 | 0.015662 | -0.033508 | 0.014553 | 21.237 | No |
| rs7758037 | 6 | 127205495 | C/G | 0.053414 | 0.010565 | -0.024508 | 0.021231 | -0.018086 | 0.019336 | -0.002257 | 0.007292 | 0.018080 | 0.014786 | -0.009544 | 0.013448 | 25.561 | No |
| rs12705389 | 7 | 106405642 | T/C | 0.058247 | 0.011988 | -0.064819 | 0.024244 | 0.028047 | 0.022163 | 0.006895 | 0.008250 | -0.004810 | 0.016404 | -0.002992 | 0.015022 | 23.608 | No |
| rs2060132 | 9 | 116938911 | C/T | 0.053500 | 0.011653 | -0.060646 | 0.023336 | -0.023784 | 0.021502 | 0.001981 | 0.008050 | -0.026676 | 0.015715 | 0.020983 | 0.014593 | 21.078 | No |
| rs72831345 | 10 | 63518748 | A/G | -0.066081 | 0.014229 | 0.017750 | 0.029085 | 0.032662 | 0.026668 | 0.002427 | 0.009791 | 0.043143 | 0.020142 | -0.042290 | 0.018377 | 21.568 | No |
| rs12801636 | 11 | 65391317 | A/G | -0.060389 | 0.011966 | 0.023074 | 0.024236 | 0.052417 | 0.022506 | -0.005051 | 0.008182 | -0.001807 | 0.016748 | 0.012405 | 0.015677 | 25.469 | No |
| rs2055450 | 11 | 100550417 | T/A | -0.060462 | 0.011496 | 0.017258 | 0.023197 | 0.021957 | 0.021229 | -0.002512 | 0.007894 | -0.043073 | 0.015829 | 0.042105 | 0.014502 | 27.661 | No |
| rs12147588 | 14 | 99068980 | C/T | 0.082514 | 0.016927 | -0.117883 | 0.034480 | -0.037021 | 0.032431 | -0.004921 | 0.011621 | 0.006589 | 0.023760 | 0.004843 | 0.022415 | 23.763 | No |
| rs7497304 | 15 | 91429176 | T/G | 0.051260 | 0.010533 | -0.036906 | 0.021439 | 0.008687 | 0.020264 | 0.008142 | 0.007214 | -0.002418 | 0.014954 | -0.023502 | 0.014167 | 23.684 | No |
| rs36034566 | 17 | 19911649 | C/A | 0.046547 | 0.009943 | -0.036848 | 0.020025 | -0.029467 | 0.018643 | -0.006423 | 0.006806 | -0.005860 | 0.013700 | 0.010872 | 0.012740 | 21.915 | No |
| rs8080754 | 17 | 62377645 | T/C | 0.051458 | 0.010783 | -0.041647 | 0.021533 | -0.029565 | 0.019566 | -0.017358 | 0.007468 | 0.027148 | 0.015099 | 0.003241 | 0.013664 | 22.773 | No |

**Table S743:** Systolic blood pressure $\rightarrow$ $\text{FEV}_1$ (17 SNPs, 0 at the stricter selection threshold)

| | | | | Exposure | | | | | | Outcome | | | | | | | |
|---|---|---|---|---|---|---|---|---|---|---|---|---|---|---|---|---|---|
| SNP | Chr | Position (bp) | EA/OA | $\hat{\gamma}_o$ | SE | $\hat{\gamma}_f$ | SE | $\hat{\gamma}_m$ | SE | $\hat{\beta}_o$ | SE | $\hat{\beta}_f$ | SE | $\hat{\beta}_m$ | SE | $F$ | Strict |
| rs41275494 | 1 | 11894133 | G/A | -0.101231 | 0.021797 | 0.036685 | 0.044309 | 0.016005 | 0.041133 | 0.003023 | 0.020222 | -0.015676 | 0.040818 | 0.015557 | 0.037795 | 21.569 | No |
| rs2235937 | 1 | 29631909 | G/A | 0.054307 | 0.011856 | -0.054366 | 0.023757 | -0.038325 | 0.022352 | 0.010099 | 0.011022 | -0.033321 | 0.021977 | 0.008440 | 0.020679 | 20.981 | No |
| rs56066659 | 1 | 39353939 | C/T | -0.061712 | 0.012830 | 0.132899 | 0.025980 | -0.018281 | 0.024334 | -0.020788 | 0.011922 | 0.030780 | 0.023900 | 0.011644 | 0.022387 | 23.136 | No |
| rs819909 | 1 | 99762785 | A/G | 0.051200 | 0.009899 | -0.054660 | 0.020094 | -0.038607 | 0.018722 | 0.009392 | 0.009201 | -0.017571 | 0.018554 | -0.008950 | 0.017271 | 26.752 | No |
| rs11886418 | 2 | 165102756 | G/C | -0.052678 | 0.010510 | 0.016810 | 0.021030 | 0.040124 | 0.018989 | 0.006816 | 0.009757 | -0.003811 | 0.019466 | -0.008987 | 0.017535 | 25.122 | No |
| rs1016463 | 3 | 8700580 | G/T | 0.054817 | 0.011764 | -0.063201 | 0.023552 | -0.037483 | 0.021278 | 0.003760 | 0.010929 | 0.024346 | 0.021793 | -0.029115 | 0.019640 | 21.713 | No |
| rs1035414 | 5 | 169925795 | G/A | -0.052646 | 0.011424 | 0.049270 | 0.022944 | 0.043476 | 0.021342 | 0.011724 | 0.010600 | 0.008703 | 0.021223 | -0.030247 | 0.019697 | 21.237 | No |
| rs7758037 | 6 | 127205495 | C/G | 0.053414 | 0.010565 | -0.024508 | 0.021231 | -0.018086 | 0.019336 | -0.006759 | 0.009841 | -0.004039 | 0.019596 | 0.004545 | 0.017842 | 25.561 | No |
| rs12705389 | 7 | 106405642 | T/C | 0.058247 | 0.011988 | -0.064819 | 0.024244 | 0.028047 | 0.022163 | -0.002680 | 0.011139 | -0.016271 | 0.022319 | 0.016645 | 0.020360 | 23.608 | No |
| rs2060132 | 9 | 116938911 | C/T | 0.053500 | 0.011653 | -0.060646 | 0.023336 | -0.023784 | 0.021502 | 0.000560 | 0.010850 | 0.002913 | 0.021542 | -0.010676 | 0.019853 | 21.078 | No |
| rs72831345 | 10 | 63518748 | A/G | -0.066081 | 0.014229 | 0.017750 | 0.029085 | 0.032662 | 0.026668 | 0.005726 | 0.013199 | 0.044063 | 0.026880 | -0.042279 | 0.024668 | 21.568 | No |
| rs12801636 | 11 | 65391317 | A/G | -0.060389 | 0.011966 | 0.023074 | 0.024236 | 0.052417 | 0.022506 | -0.024887 | 0.011123 | 0.015382 | 0.022441 | 0.023396 | 0.020805 | 25.469 | No |
| rs2055450 | 11 | 100550417 | T/A | -0.060462 | 0.011496 | 0.017258 | 0.023197 | 0.021957 | 0.021229 | 0.010206 | 0.010704 | -0.003964 | 0.021407 | -0.000538 | 0.019558 | 27.661 | No |
| rs12147588 | 14 | 99068980 | C/T | 0.082514 | 0.016927 | -0.117883 | 0.034480 | -0.037021 | 0.032431 | -0.022966 | 0.015729 | 0.029951 | 0.031748 | -0.000781 | 0.029794 | 23.763 | No |
| rs7497304 | 15 | 91429176 | T/G | 0.051260 | 0.010533 | -0.036906 | 0.021439 | 0.008687 | 0.020264 | 0.002311 | 0.009764 | 0.019294 | 0.019739 | -0.014839 | 0.018661 | 23.684 | No |
| rs36034566 | 17 | 19911649 | C/A | 0.046547 | 0.009943 | -0.036848 | 0.020025 | -0.029467 | 0.018643 | 0.017321 | 0.009243 | -0.029415 | 0.018504 | -0.007878 | 0.017217 | 21.915 | No |
| rs8080754 | 17 | 62377645 | T/C | 0.051458 | 0.010783 | -0.041647 | 0.021533 | -0.029565 | 0.019566 | -0.002889 | 0.010028 | -0.000534 | 0.019910 | 0.019104 | 0.018055 | 22.773 | No |

**Table S744:** Systolic blood pressure $\rightarrow$ Hay fever (17 SNPs, 0 at the stricter selection threshold)

| | | | | Exposure | | | | | | Outcome | | | | | | | |
|---|---|---|---|---|---|---|---|---|---|---|---|---|---|---|---|---|---|
| SNP | Chr | Position (bp) | EA/OA | $\hat{\gamma}_o$ | SE | $\hat{\gamma}_f$ | SE | $\hat{\gamma}_m$ | SE | $\hat{\beta}_o$ | SE | $\hat{\beta}_f$ | SE | $\hat{\beta}_m$ | SE | $F$ | Strict |
| rs41275494 | 1 | 11894133 | G/A | -0.101231 | 0.021797 | 0.036685 | 0.044309 | 0.016005 | 0.041133 | -0.000956 | 0.008827 | -0.021721 | 0.018070 | 0.025661 | 0.016968 | 21.569 | No |
| rs2235937 | 1 | 29631909 | G/A | 0.054307 | 0.011856 | -0.054366 | 0.023757 | -0.038325 | 0.022352 | 0.001218 | 0.004784 | -0.014595 | 0.009758 | 0.012254 | 0.009202 | 20.981 | No |
| rs56066659 | 1 | 39353939 | C/T | -0.061712 | 0.012830 | 0.132899 | 0.025980 | -0.018281 | 0.024334 | 0.002888 | 0.005176 | -0.006056 | 0.010617 | -0.002677 | 0.010006 | 23.136 | No |
| rs819909 | 1 | 99762785 | A/G | 0.051200 | 0.009899 | -0.054660 | 0.020094 | -0.038607 | 0.018722 | 0.004359 | 0.003984 | 0.000287 | 0.008201 | -0.009943 | 0.007667 | 26.752 | No |
| rs11886418 | 2 | 165102756 | G/C | -0.052678 | 0.010510 | 0.016810 | 0.021030 | 0.040124 | 0.018989 | -0.001554 | 0.004260 | -0.001496 | 0.008549 | 0.002910 | 0.007743 | 25.122 | No |
| rs1016463 | 3 | 8700580 | G/T | 0.054817 | 0.011764 | -0.063201 | 0.023552 | -0.037483 | 0.021278 | -0.006652 | 0.004753 | 0.006530 | 0.009564 | 0.004324 | 0.008711 | 21.713 | No |
| rs1035414 | 5 | 169925795 | G/A | -0.052646 | 0.011424 | 0.049270 | 0.022944 | 0.043476 | 0.021342 | 0.001413 | 0.004607 | 0.000252 | 0.009357 | -0.001854 | 0.008692 | 21.237 | No |
| rs7758037 | 6 | 127205495 | C/G | 0.053414 | 0.010565 | -0.024508 | 0.021231 | -0.018086 | 0.019336 | 0.009754 | 0.004283 | -0.023780 | 0.008662 | 0.007833 | 0.007888 | 25.561 | No |
| rs12705389 | 7 | 106405642 | T/C | 0.058247 | 0.011988 | -0.064819 | 0.024244 | 0.028047 | 0.022163 | -0.001736 | 0.004851 | -0.004435 | 0.009926 | 0.010573 | 0.009087 | 23.608 | No |
| rs2060132 | 9 | 116938911 | C/T | 0.053500 | 0.011653 | -0.060646 | 0.023336 | -0.023784 | 0.021502 | 0.007860 | 0.004741 | -0.014261 | 0.009593 | 0.001752 | 0.008851 | 21.078 | No |
| rs72831345 | 10 | 63518748 | A/G | -0.066081 | 0.014229 | 0.017750 | 0.029085 | 0.032662 | 0.026668 | 0.005337 | 0.005727 | -0.015440 | 0.011847 | 0.004692 | 0.010907 | 21.568 | No |
| rs12801636 | 11 | 65391317 | A/G | -0.060389 | 0.011966 | 0.023074 | 0.024236 | 0.052417 | 0.022506 | -0.006845 | 0.004823 | 0.000490 | 0.009841 | 0.009163 | 0.009162 | 25.469 | No |
| rs2055450 | 11 | 100550417 | T/A | -0.060462 | 0.011496 | 0.017258 | 0.023197 | 0.021957 | 0.021229 | 0.000823 | 0.004648 | -0.012891 | 0.009514 | 0.016263 | 0.008727 | 27.661 | No |
| rs12147588 | 14 | 99068980 | C/T | 0.082514 | 0.016927 | -0.117883 | 0.034480 | -0.037021 | 0.032431 | 0.006072 | 0.006808 | -0.012027 | 0.013967 | -0.000813 | 0.013144 | 23.763 | No |
| rs7497304 | 15 | 91429176 | T/G | 0.051260 | 0.010533 | -0.036906 | 0.021439 | 0.008687 | 0.020264 | -0.006835 | 0.004239 | 0.016117 | 0.008758 | -0.006137 | 0.008295 | 23.684 | No |
| rs36034566 | 17 | 19911649 | C/A | 0.046547 | 0.009943 | -0.036848 | 0.020025 | -0.029467 | 0.018643 | -0.003518 | 0.004009 | 0.007916 | 0.008195 | 0.002695 | 0.007667 | 21.915 | No |
| rs8080754 | 17 | 62377645 | T/C | 0.051458 | 0.010783 | -0.041647 | 0.021533 | -0.029565 | 0.019566 | -0.002651 | 0.004376 | -0.002059 | 0.008824 | 0.009257 | 0.008032 | 22.773 | No |

**Table S745:** Systolic blood pressure → HDL cholesterol (17 SNPs, 0 at the stricter selection threshold)

| | | | | Exposure | | | | | | Outcome | | | | | | | |
|---|---|---|---|---|---|---|---|---|---|---|---|---|---|---|---|---|---|
| SNP | Chr | Position (bp) | EA/OA | $\hat{\gamma}_o$ | SE | $\hat{\gamma}_f$ | SE | $\hat{\gamma}_m$ | SE | $\hat{\beta}_o$ | SE | $\hat{\beta}_f$ | SE | $\hat{\beta}_m$ | SE | $F$ | Strict |
| rs41275494 | 1 | 11894133 | G/A | -0.101231 | 0.021797 | 0.036685 | 0.044309 | 0.016005 | 0.041133 | 0.013187 | 0.022754 | -0.004480 | 0.046011 | -0.032225 | 0.042879 | 21.569 | No |
| rs2235937 | 1 | 29631909 | G/A | 0.054307 | 0.011856 | -0.054366 | 0.023757 | -0.038325 | 0.022352 | -0.000785 | 0.012479 | 0.031538 | 0.025042 | -0.016141 | 0.023551 | 20.981 | No |
| rs56066659 | 1 | 39353939 | C/T | -0.061712 | 0.012830 | 0.132899 | 0.025980 | -0.018281 | 0.024334 | 0.002258 | 0.013469 | 0.030984 | 0.027236 | -0.045883 | 0.025699 | 23.136 | No |
| rs819909 | 1 | 99762785 | A/G | 0.051200 | 0.009899 | -0.054660 | 0.020094 | -0.038607 | 0.018722 | 0.005722 | 0.010360 | -0.027099 | 0.021013 | 0.015384 | 0.019587 | 26.752 | No |
| rs11886418 | 2 | 165102756 | G/C | -0.052678 | 0.010510 | 0.016810 | 0.021030 | 0.040124 | 0.018989 | -0.017448 | 0.010990 | 0.042377 | 0.021963 | -0.009473 | 0.019846 | 25.122 | No |
| rs1016463 | 3 | 8700580 | G/T | 0.054817 | 0.011764 | -0.063201 | 0.023552 | -0.037483 | 0.021278 | -0.015750 | 0.012318 | -0.000699 | 0.024733 | 0.024090 | 0.022325 | 21.713 | No |
| rs1035414 | 5 | 169925795 | G/A | -0.052646 | 0.011424 | 0.049270 | 0.022944 | 0.043476 | 0.021342 | 0.010739 | 0.012003 | -0.031164 | 0.024227 | -0.006586 | 0.022482 | 21.237 | No |
| rs7758037 | 6 | 127205495 | C/G | 0.053414 | 0.010565 | -0.024508 | 0.021231 | -0.018086 | 0.019336 | -0.002807 | 0.011054 | -0.003589 | 0.022216 | 0.018513 | 0.020289 | 25.561 | No |
| rs12705389 | 7 | 106405642 | T/C | 0.058247 | 0.011988 | -0.064819 | 0.024244 | 0.028047 | 0.022163 | -0.007442 | 0.012549 | 0.014628 | 0.025448 | 0.000933 | 0.023280 | 23.608 | No |
| rs2060132 | 9 | 116938911 | C/T | 0.053500 | 0.011653 | -0.060646 | 0.023336 | -0.023784 | 0.021502 | -0.016808 | 0.012230 | 0.021165 | 0.024548 | -0.004383 | 0.022627 | 21.078 | No |
| rs72831345 | 10 | 63518748 | A/G | -0.066081 | 0.014229 | 0.017750 | 0.029085 | 0.032662 | 0.026668 | 0.008257 | 0.014920 | 0.002499 | 0.030626 | -0.017439 | 0.028094 | 21.568 | No |
| rs12801636 | 11 | 65391317 | A/G | -0.060389 | 0.011966 | 0.023074 | 0.024236 | 0.052417 | 0.022506 | 0.025915 | 0.012576 | -0.012511 | 0.025554 | 0.000832 | 0.023773 | 25.469 | No |
| rs2055450 | 11 | 100550417 | T/A | -0.060462 | 0.011496 | 0.017258 | 0.023197 | 0.021957 | 0.021229 | 0.001946 | 0.012025 | 0.033392 | 0.024381 | -0.036423 | 0.022295 | 27.661 | No |
| rs12147588 | 14 | 99068980 | C/T | 0.082514 | 0.016927 | -0.117883 | 0.034480 | -0.037021 | 0.032431 | -0.000394 | 0.017729 | 0.021065 | 0.036149 | -0.013402 | 0.034036 | 23.763 | No |
| rs7497304 | 15 | 91429176 | T/G | 0.051260 | 0.010533 | -0.036906 | 0.021439 | 0.008687 | 0.020264 | 0.009171 | 0.011058 | 0.032402 | 0.022527 | -0.026991 | 0.021323 | 23.684 | No |
| rs36034566 | 17 | 19911649 | C/A | 0.046547 | 0.009943 | -0.036848 | 0.020025 | -0.029467 | 0.018643 | -0.000978 | 0.010424 | -0.006301 | 0.021055 | 0.008290 | 0.019632 | 21.915 | No |
| rs8080754 | 17 | 62377645 | T/C | 0.051458 | 0.010783 | -0.041647 | 0.021533 | -0.029565 | 0.019566 | 0.015903 | 0.011269 | 0.008136 | 0.022492 | -0.022386 | 0.020450 | 22.773 | No |

**Table S746:** Systolic blood pressure → Height (17 SNPs, 0 at the stricter selection threshold)

| | | | | Exposure | | | | | | Outcome | | | | | | | |
|---|---|---|---|---|---|---|---|---|---|---|---|---|---|---|---|---|---|
| SNP | Chr | Position (bp) | EA/OA | $\hat{\gamma}_o$ | SE | $\hat{\gamma}_f$ | SE | $\hat{\gamma}_m$ | SE | $\hat{\beta}_o$ | SE | $\hat{\beta}_f$ | SE | $\hat{\beta}_m$ | SE | $F$ | Strict |
| rs41275494 | 1 | 11894133 | G/A | -0.101231 | 0.021797 | 0.036685 | 0.044309 | 0.016005 | 0.041133 | 0.009890 | 0.018019 | 0.036497 | 0.035871 | -0.055004 | 0.033427 | 21.569 | No |
| rs2235937 | 1 | 29631909 | G/A | 0.054307 | 0.011856 | -0.054366 | 0.023757 | -0.038325 | 0.022352 | 0.002618 | 0.009877 | 0.026350 | 0.019326 | -0.025134 | 0.018290 | 20.981 | No |
| rs56066659 | 1 | 39353939 | C/T | -0.061712 | 0.012830 | 0.132899 | 0.025980 | -0.018281 | 0.024334 | -0.010001 | 0.010683 | -0.037505 | 0.021163 | 0.054007 | 0.019896 | 23.136 | No |
| rs819909 | 1 | 99762785 | A/G | 0.051200 | 0.009899 | -0.054660 | 0.020094 | -0.038607 | 0.018722 | -0.007357 | 0.008236 | -0.014370 | 0.016297 | 0.027184 | 0.015231 | 26.752 | No |
| rs11886418 | 2 | 165102756 | G/C | -0.052678 | 0.010510 | 0.016810 | 0.021030 | 0.040124 | 0.018989 | -0.005470 | 0.008602 | 0.022678 | 0.017013 | -0.023141 | 0.015447 | 25.122 | No |
| rs1016463 | 3 | 8700580 | G/T | 0.054817 | 0.011764 | -0.063201 | 0.023552 | -0.037483 | 0.021278 | -0.010790 | 0.009650 | 0.035666 | 0.019033 | -0.016524 | 0.017281 | 21.713 | No |
| rs1035414 | 5 | 169925795 | G/A | -0.052646 | 0.011424 | 0.049270 | 0.022944 | 0.043476 | 0.021342 | -0.001690 | 0.009521 | -0.010337 | 0.018657 | 0.019567 | 0.017386 | 21.237 | No |
| rs7758037 | 6 | 127205495 | C/G | 0.053414 | 0.010565 | -0.024508 | 0.021231 | -0.018086 | 0.019336 | 0.012196 | 0.008628 | 0.026835 | 0.017084 | -0.024718 | 0.015671 | 25.561 | No |
| rs12705389 | 7 | 106405642 | T/C | 0.058247 | 0.011988 | -0.064819 | 0.024244 | 0.028047 | 0.022163 | 0.005093 | 0.009874 | -0.007855 | 0.019518 | -0.008847 | 0.017928 | 23.608 | No |
| rs2060132 | 9 | 116938911 | C/T | 0.053500 | 0.011653 | -0.060646 | 0.023336 | -0.023784 | 0.021502 | 0.015516 | 0.009570 | -0.004945 | 0.018795 | -0.012888 | 0.017419 | 21.078 | No |
| rs72831345 | 10 | 63518748 | A/G | -0.066081 | 0.014229 | 0.017750 | 0.029085 | 0.032662 | 0.026668 | -0.011714 | 0.011755 | 0.012360 | 0.023598 | 0.003438 | 0.021772 | 21.568 | No |
| rs12801636 | 11 | 65391317 | A/G | -0.060389 | 0.011966 | 0.023074 | 0.024236 | 0.052417 | 0.022506 | -0.008807 | 0.009965 | 0.012485 | 0.019667 | -0.002552 | 0.018262 | 25.469 | No |
| rs2055450 | 11 | 100550417 | T/A | -0.060462 | 0.011496 | 0.017258 | 0.023197 | 0.021957 | 0.021229 | 0.002476 | 0.009442 | -0.012428 | 0.018699 | 0.019452 | 0.017211 | 27.661 | No |
| rs12147588 | 14 | 99068980 | C/T | 0.082514 | 0.016927 | -0.117883 | 0.034480 | -0.037021 | 0.032431 | 0.014095 | 0.014056 | -0.027733 | 0.027925 | -0.004593 | 0.026373 | 23.763 | No |
| rs7497304 | 15 | 91429176 | T/G | 0.051260 | 0.010533 | -0.036906 | 0.021439 | 0.008687 | 0.020264 | -0.004786 | 0.008783 | 0.005145 | 0.017412 | -0.009767 | 0.016515 | 23.684 | No |
| rs36034566 | 17 | 19911649 | C/A | 0.046547 | 0.009943 | -0.036848 | 0.020025 | -0.029467 | 0.018643 | -0.003122 | 0.008273 | -0.011945 | 0.016231 | 0.004062 | 0.015168 | 21.915 | No |
| rs8080754 | 17 | 62377645 | T/C | 0.051458 | 0.010783 | -0.041647 | 0.021533 | -0.029565 | 0.019566 | 0.003782 | 0.008817 | 0.012961 | 0.017319 | -0.029194 | 0.015864 | 22.773 | No |

**Table S747:** Systolic blood pressure → Hourly income (17 SNPs, 0 at the stricter selection threshold)

| | | | | Exposure | | | | | | Outcome | | | | | | | |
|---|---|---|---|---|---|---|---|---|---|---|---|---|---|---|---|---|---|
| SNP | Chr | Position (bp) | EA/OA | $\hat{\gamma}_o$ | SE | $\hat{\gamma}_f$ | SE | $\hat{\gamma}_m$ | SE | $\hat{\beta}_o$ | SE | $\hat{\beta}_f$ | SE | $\hat{\beta}_m$ | SE | $F$ | Strict |
| rs41275494 | 1 | 11894133 | G/A | -0.101231 | 0.021797 | 0.036685 | 0.044309 | 0.016005 | 0.041133 | 0.001383 | 0.026056 | 0.033846 | 0.048293 | -0.021575 | 0.044154 | 21.569 | No |
| rs2235937 | 1 | 29631909 | G/A | 0.054307 | 0.011856 | -0.054366 | 0.023757 | -0.038325 | 0.022352 | -0.001960 | 0.014294 | -0.005852 | 0.026197 | 0.002396 | 0.024383 | 20.981 | No |
| rs56066659 | 1 | 39353939 | C/T | -0.061712 | 0.012830 | 0.132899 | 0.025980 | -0.018281 | 0.024334 | 0.001605 | 0.015498 | -0.016487 | 0.028505 | 0.011863 | 0.026570 | 23.136 | No |
| rs819909 | 1 | 99762785 | A/G | 0.051200 | 0.009899 | -0.054660 | 0.020094 | -0.038607 | 0.018722 | -0.002201 | 0.011897 | -0.022553 | 0.022089 | 0.013457 | 0.020312 | 26.752 | No |
| rs11886418 | 2 | 165102756 | G/C | -0.052678 | 0.010510 | 0.016810 | 0.021030 | 0.040124 | 0.018989 | -0.007515 | 0.012665 | -0.015294 | 0.023181 | 0.030161 | 0.020522 | 25.122 | No |
| rs1016463 | 3 | 8700580 | G/T | 0.054817 | 0.011764 | -0.063201 | 0.023552 | -0.037483 | 0.021278 | 0.017289 | 0.014190 | -0.045623 | 0.026050 | 0.016243 | 0.023084 | 21.713 | No |
| rs1035414 | 5 | 169925795 | G/A | -0.052646 | 0.011424 | 0.049270 | 0.022944 | 0.043476 | 0.021342 | 0.001600 | 0.013769 | -0.023541 | 0.025237 | 0.030861 | 0.023143 | 21.237 | No |
| rs7758037 | 6 | 127205495 | C/G | 0.053414 | 0.010565 | -0.024508 | 0.021231 | -0.018086 | 0.019336 | 0.017902 | 0.012806 | -0.018885 | 0.023544 | -0.011786 | 0.021033 | 25.561 | No |
| rs12705389 | 7 | 106405642 | T/C | 0.058247 | 0.011988 | -0.064819 | 0.024244 | 0.028047 | 0.022163 | -0.001380 | 0.014506 | 0.005962 | 0.026789 | -0.001067 | 0.024057 | 23.608 | No |
| rs2060132 | 9 | 116938911 | C/T | 0.053500 | 0.011653 | -0.060646 | 0.023336 | -0.023784 | 0.021502 | 0.007937 | 0.014067 | -0.002088 | 0.025740 | 0.000613 | 0.023242 | 21.078 | No |
| rs72831345 | 10 | 63518748 | A/G | -0.066081 | 0.014229 | 0.017750 | 0.029085 | 0.032662 | 0.026668 | 0.008124 | 0.017155 | 0.032559 | 0.032020 | -0.038299 | 0.028984 | 21.568 | No |
| rs12801636 | 11 | 65391317 | A/G | -0.060389 | 0.011966 | 0.023074 | 0.024236 | 0.052417 | 0.022506 | 0.000320 | 0.014439 | -0.026674 | 0.026808 | 0.041910 | 0.024483 | 25.469 | No |
| rs2055450 | 11 | 100550417 | T/A | -0.060462 | 0.011496 | 0.017258 | 0.023197 | 0.021957 | 0.021229 | -0.012798 | 0.013807 | -0.001482 | 0.025474 | 0.033763 | 0.022901 | 27.661 | No |
| rs12147588 | 14 | 99068980 | C/T | 0.082514 | 0.016927 | -0.117883 | 0.034480 | -0.037021 | 0.032431 | 0.036449 | 0.020399 | -0.005175 | 0.037943 | -0.065952 | 0.035294 | 23.763 | No |
| rs7497304 | 15 | 91429176 | T/G | 0.051260 | 0.010533 | -0.036906 | 0.021439 | 0.008687 | 0.020264 | 0.001899 | 0.012700 | 0.019226 | 0.023560 | -0.030289 | 0.022016 | 23.684 | No |
| rs36034566 | 17 | 19911649 | C/A | 0.046547 | 0.009943 | -0.036848 | 0.020025 | -0.029467 | 0.018643 | 0.002813 | 0.011960 | -0.000483 | 0.022031 | -0.023194 | 0.020236 | 21.915 | No |
| rs8080754 | 17 | 62377645 | T/C | 0.051458 | 0.010783 | -0.041647 | 0.021533 | -0.029565 | 0.019566 | 0.008468 | 0.012995 | -0.021431 | 0.023749 | 0.009915 | 0.021232 | 22.773 | No |

**Table S748:** Systolic blood pressure → Household income (17 SNPs, 0 at the stricter selection threshold)

| | | | | Exposure | | | | | | Outcome | | | | | | | |
|---|---|---|---|---|---|---|---|---|---|---|---|---|---|---|---|---|---|
| SNP | Chr | Position (bp) | EA/OA | $\hat{\gamma}_o$ | SE | $\hat{\gamma}_f$ | SE | $\hat{\gamma}_m$ | SE | $\hat{\beta}_o$ | SE | $\hat{\beta}_f$ | SE | $\hat{\beta}_m$ | SE | $F$ | Strict |
| rs41275494 | 1 | 11894133 | G/A | -0.101231 | 0.021797 | 0.036685 | 0.044309 | 0.016005 | 0.041133 | 0.009084 | 0.021445 | 0.025527 | 0.042380 | -0.032488 | 0.039277 | 21.569 | No |
| rs2235937 | 1 | 29631909 | G/A | 0.054307 | 0.011856 | -0.054366 | 0.023757 | -0.038325 | 0.022352 | -0.009012 | 0.011638 | 0.017607 | 0.022767 | -0.007078 | 0.021359 | 20.981 | No |
| rs56066659 | 1 | 39353939 | C/T | -0.061712 | 0.012830 | 0.132899 | 0.025980 | -0.018281 | 0.024334 | -0.008947 | 0.012611 | -0.007710 | 0.024783 | 0.026231 | 0.023149 | 23.136 | No |
| rs819909 | 1 | 99762785 | A/G | 0.051200 | 0.009899 | -0.054660 | 0.020094 | -0.038607 | 0.018722 | 0.002506 | 0.009707 | -0.004448 | 0.019303 | -0.007366 | 0.017931 | 26.752 | No |
| rs11886418 | 2 | 165102756 | G/C | -0.052678 | 0.010510 | 0.016810 | 0.021030 | 0.040124 | 0.018989 | -0.000145 | 0.010297 | 0.011985 | 0.020171 | -0.009888 | 0.018146 | 25.122 | No |
| rs1016463 | 3 | 8700580 | G/T | 0.054817 | 0.011764 | -0.063201 | 0.023552 | -0.037483 | 0.021278 | 0.030111 | 0.011545 | -0.080160 | 0.022621 | 0.015029 | 0.020334 | 21.713 | No |
| rs1035414 | 5 | 169925795 | G/A | -0.052646 | 0.011424 | 0.049270 | 0.022944 | 0.043476 | 0.021342 | 0.014439 | 0.011187 | -0.015702 | 0.022032 | -0.002079 | 0.020448 | 21.237 | No |
| rs7758037 | 6 | 127205495 | C/G | 0.053414 | 0.010565 | -0.024508 | 0.021231 | -0.018086 | 0.019336 | 0.011139 | 0.010379 | -0.006129 | 0.020354 | -0.006569 | 0.018442 | 25.561 | No |
| rs12705389 | 7 | 106405642 | T/C | 0.058247 | 0.011988 | -0.064819 | 0.024244 | 0.028047 | 0.022163 | 0.008635 | 0.011770 | -0.005323 | 0.023178 | -0.004415 | 0.021178 | 23.608 | No |
| rs2060132 | 9 | 116938911 | C/T | 0.053500 | 0.011653 | -0.060646 | 0.023336 | -0.023784 | 0.021502 | -0.009182 | 0.011408 | 0.018778 | 0.022363 | 0.001099 | 0.020509 | 21.078 | No |
| rs72831345 | 10 | 63518748 | A/G | -0.066081 | 0.014229 | 0.017750 | 0.029085 | 0.032662 | 0.026668 | 0.033998 | 0.013932 | -0.035088 | 0.027861 | -0.029919 | 0.025467 | 21.568 | No |
| rs12801636 | 11 | 65391317 | A/G | -0.060389 | 0.011966 | 0.023074 | 0.024236 | 0.052417 | 0.022506 | 0.005109 | 0.011745 | 0.011443 | 0.023206 | -0.014925 | 0.021464 | 25.469 | No |
| rs2055450 | 11 | 100550417 | T/A | -0.060462 | 0.011496 | 0.017258 | 0.023197 | 0.021957 | 0.021229 | 0.002139 | 0.011268 | -0.024359 | 0.022220 | 0.029008 | 0.020252 | 27.661 | No |
| rs12147588 | 14 | 99068980 | C/T | 0.082514 | 0.016927 | -0.117883 | 0.034480 | -0.037021 | 0.032431 | -0.012043 | 0.016630 | 0.050421 | 0.032972 | -0.027115 | 0.030920 | 23.763 | No |
| rs7497304 | 15 | 91429176 | T/G | 0.051260 | 0.010533 | -0.036906 | 0.021439 | 0.008687 | 0.020264 | -0.011163 | 0.010355 | 0.008056 | 0.020552 | -0.001978 | 0.019328 | 23.684 | No |
| rs36034566 | 17 | 19911649 | C/A | 0.046547 | 0.009943 | -0.036848 | 0.020025 | -0.029467 | 0.018643 | 0.018501 | 0.009770 | -0.031186 | 0.019292 | -0.009848 | 0.017893 | 21.915 | No |
| rs8080754 | 17 | 62377645 | T/C | 0.051458 | 0.010783 | -0.041647 | 0.021533 | -0.029565 | 0.019566 | -0.013201 | 0.010585 | 0.012605 | 0.020783 | 0.025298 | 0.018776 | 22.773 | No |

**Table S749:** Systolic blood pressure → Migraine (17 SNPs, 0 at the stricter selection threshold)

| | | | | Exposure | | | | | | Outcome | | | | | | | |
|---|---|---|---|---|---|---|---|---|---|---|---|---|---|---|---|---|---|
| SNP | Chr | Position (bp) | EA/OA | $\hat{\gamma}_o$ | SE | $\hat{\gamma}_f$ | SE | $\hat{\gamma}_m$ | SE | $\hat{\beta}_o$ | SE | $\hat{\beta}_f$ | SE | $\hat{\beta}_m$ | SE | $F$ | Strict |
| rs41275494 | 1 | 11894133 | G/A | -0.101231 | 0.021797 | 0.036685 | 0.044309 | 0.016005 | 0.041133 | 0.004021 | 0.006978 | 0.023658 | 0.014071 | -0.028979 | 0.013059 | 21.569 | No |
| rs2235937 | 1 | 29631909 | G/A | 0.054307 | 0.011856 | -0.054366 | 0.023757 | -0.038325 | 0.022352 | -0.000043 | 0.003795 | -0.005022 | 0.007548 | 0.005998 | 0.007094 | 20.981 | No |
| rs56066659 | 1 | 39353939 | C/T | -0.061712 | 0.012830 | 0.132899 | 0.025980 | -0.018281 | 0.024334 | 0.004292 | 0.004096 | -0.008955 | 0.008255 | 0.001797 | 0.007733 | 23.136 | No |
| rs819909 | 1 | 99762785 | A/G | 0.051200 | 0.009899 | -0.054660 | 0.020094 | -0.038607 | 0.018722 | 0.002814 | 0.003159 | 0.003987 | 0.006369 | -0.007822 | 0.005926 | 26.752 | No |
| rs11886418 | 2 | 165102756 | G/C | -0.052678 | 0.010510 | 0.016810 | 0.021030 | 0.040124 | 0.018989 | 0.000094 | 0.003386 | -0.004552 | 0.006704 | 0.006760 | 0.006039 | 25.122 | No |
| rs1016463 | 3 | 8700580 | G/T | 0.054817 | 0.011764 | -0.063201 | 0.023552 | -0.037483 | 0.021278 | -0.008465 | 0.003780 | 0.011120 | 0.007502 | 0.004267 | 0.006756 | 21.713 | No |
| rs1035414 | 5 | 169925795 | G/A | -0.052646 | 0.011424 | 0.049270 | 0.022944 | 0.043476 | 0.021342 | -0.007753 | 0.003652 | 0.001885 | 0.007289 | 0.012734 | 0.006769 | 21.237 | No |
| rs7758037 | 6 | 127205495 | C/G | 0.053414 | 0.010565 | -0.024508 | 0.021231 | -0.018086 | 0.019336 | 0.003520 | 0.003406 | -0.006459 | 0.006756 | -0.002038 | 0.006140 | 25.561 | No |
| rs12705389 | 7 | 106405642 | T/C | 0.058247 | 0.011988 | -0.064819 | 0.024244 | 0.028047 | 0.022163 | -0.000746 | 0.003849 | 0.004908 | 0.007730 | -0.002818 | 0.007051 | 23.608 | No |
| rs2060132 | 9 | 116938911 | C/T | 0.053500 | 0.011653 | -0.060646 | 0.023336 | -0.023784 | 0.021502 | -0.005579 | 0.003750 | 0.002103 | 0.007408 | 0.007956 | 0.006812 | 21.078 | No |
| rs72831345 | 10 | 63518748 | A/G | -0.066081 | 0.014229 | 0.017750 | 0.029085 | 0.032662 | 0.026668 | 0.000976 | 0.004559 | 0.010405 | 0.009241 | -0.013900 | 0.008457 | 21.568 | No |
| rs12801636 | 11 | 65391317 | A/G | -0.060389 | 0.011966 | 0.023074 | 0.024236 | 0.052417 | 0.022506 | 0.002773 | 0.003822 | 0.006548 | 0.007699 | -0.007157 | 0.007144 | 25.469 | No |
| rs2055450 | 11 | 100550417 | T/A | -0.060462 | 0.011496 | 0.017258 | 0.023197 | 0.021957 | 0.021229 | -0.005700 | 0.003701 | 0.004515 | 0.007373 | 0.008514 | 0.006733 | 27.661 | No |
| rs12147588 | 14 | 99068980 | C/T | 0.082514 | 0.016927 | -0.117883 | 0.034480 | -0.037021 | 0.032431 | 0.009869 | 0.005412 | -0.011275 | 0.010933 | -0.004034 | 0.010231 | 23.763 | No |
| rs7497304 | 15 | 91429176 | T/G | 0.051260 | 0.010533 | -0.036906 | 0.021439 | 0.008687 | 0.020264 | -0.001324 | 0.003362 | 0.005516 | 0.006811 | -0.002543 | 0.006435 | 23.684 | No |
| rs36034566 | 17 | 19911649 | C/A | 0.046547 | 0.009943 | -0.036848 | 0.020025 | -0.029467 | 0.018643 | 0.006539 | 0.003174 | -0.002600 | 0.006366 | -0.007207 | 0.005927 | 21.915 | No |
| rs8080754 | 17 | 62377645 | T/C | 0.051458 | 0.010783 | -0.041647 | 0.021533 | -0.029565 | 0.019566 | -0.008744 | 0.003477 | 0.015507 | 0.006850 | 0.002465 | 0.006205 | 22.773 | No |

**Table S750:** Systolic blood pressure → Morningness (17 SNPs, 0 at the stricter selection threshold)

| | | | | Exposure | | | | | | Outcome | | | | | | | |
|---|---|---|---|---|---|---|---|---|---|---|---|---|---|---|---|---|---|
| SNP | Chr | Position (bp) | EA/OA | $\hat{\gamma}_o$ | SE | $\hat{\gamma}_f$ | SE | $\hat{\gamma}_m$ | SE | $\hat{\beta}_o$ | SE | $\hat{\beta}_f$ | SE | $\hat{\beta}_m$ | SE | $F$ | Strict |
| rs41275494 | 1 | 11894133 | G/A | -0.101231 | 0.021797 | 0.036685 | 0.044309 | 0.016005 | 0.041133 | 0.011235 | 0.021936 | -0.062525 | 0.044246 | 0.035357 | 0.040965 | 21.569 | No |
| rs2235937 | 1 | 29631909 | G/A | 0.054307 | 0.011856 | -0.054366 | 0.023757 | -0.038325 | 0.022352 | 0.014005 | 0.011942 | 0.007609 | 0.023773 | -0.041371 | 0.022356 | 20.981 | No |
| rs56066659 | 1 | 39353939 | C/T | -0.061712 | 0.012830 | 0.132899 | 0.025980 | -0.018281 | 0.024334 | -0.024024 | 0.012900 | 0.022169 | 0.025982 | 0.021202 | 0.024326 | 23.136 | No |
| rs819909 | 1 | 99762785 | A/G | 0.051200 | 0.009899 | -0.054660 | 0.020094 | -0.038607 | 0.018722 | 0.004336 | 0.009952 | 0.012281 | 0.020111 | -0.014842 | 0.018724 | 26.752 | No |
| rs11886418 | 2 | 165102756 | G/C | -0.052678 | 0.010510 | 0.016810 | 0.021030 | 0.040124 | 0.018989 | -0.002256 | 0.010610 | 0.015374 | 0.021064 | -0.027276 | 0.018980 | 25.122 | No |
| rs1016463 | 3 | 8700580 | G/T | 0.054817 | 0.011764 | -0.063201 | 0.023552 | -0.037483 | 0.021278 | 0.011002 | 0.011866 | 0.003075 | 0.023578 | -0.029664 | 0.021250 | 21.713 | No |
| rs1035414 | 5 | 169925795 | G/A | -0.052646 | 0.011424 | 0.049270 | 0.022944 | 0.043476 | 0.021342 | 0.003533 | 0.011499 | 0.009871 | 0.022994 | -0.014748 | 0.021359 | 21.237 | No |
| rs7758037 | 6 | 127205495 | C/G | 0.053414 | 0.010565 | -0.024508 | 0.021231 | -0.018086 | 0.019336 | -0.007179 | 0.010688 | -0.009018 | 0.021252 | 0.023674 | 0.019313 | 25.561 | No |
| rs12705389 | 7 | 106405642 | T/C | 0.058247 | 0.011988 | -0.064819 | 0.024244 | 0.028047 | 0.022163 | 0.005537 | 0.012094 | 0.002509 | 0.024230 | -0.028625 | 0.022131 | 23.608 | No |
| rs2060132 | 9 | 116938911 | C/T | 0.053500 | 0.011653 | -0.060646 | 0.023336 | -0.023784 | 0.021502 | -0.014723 | 0.011773 | -0.015868 | 0.023371 | 0.036267 | 0.021498 | 21.078 | No |
| rs72831345 | 10 | 63518748 | A/G | -0.066081 | 0.014229 | 0.017750 | 0.029085 | 0.032662 | 0.026668 | -0.014307 | 0.014346 | 0.029748 | 0.029099 | -0.007755 | 0.026644 | 21.568 | No |
| rs12801636 | 11 | 65391317 | A/G | -0.060389 | 0.011966 | 0.023074 | 0.024236 | 0.052417 | 0.022506 | -0.005334 | 0.012040 | 0.008990 | 0.024234 | 0.006815 | 0.022451 | 25.469 | No |
| rs2055450 | 11 | 100550417 | T/A | -0.060462 | 0.011496 | 0.017258 | 0.023197 | 0.021957 | 0.021229 | -0.011606 | 0.011611 | -0.001048 | 0.023237 | 0.022613 | 0.021234 | 27.661 | No |
| rs12147588 | 14 | 99068980 | C/T | 0.082514 | 0.016927 | -0.117883 | 0.034480 | -0.037021 | 0.032431 | -0.031509 | 0.017019 | 0.084873 | 0.034480 | -0.017329 | 0.032389 | 23.763 | No |
| rs7497304 | 15 | 91429176 | T/G | 0.051260 | 0.010533 | -0.036906 | 0.021439 | 0.008687 | 0.020264 | 0.015785 | 0.010577 | -0.026552 | 0.021392 | 0.000826 | 0.020196 | 23.684 | No |
| rs36034566 | 17 | 19911649 | C/A | 0.046547 | 0.009943 | -0.036848 | 0.020025 | -0.029467 | 0.018643 | 0.014380 | 0.009995 | -0.044111 | 0.020055 | 0.008598 | 0.018656 | 21.915 | No |
| rs8080754 | 17 | 62377645 | T/C | 0.051458 | 0.010783 | -0.041647 | 0.021533 | -0.029565 | 0.019566 | 0.004738 | 0.010907 | -0.042066 | 0.021580 | 0.035363 | 0.019559 | 22.773 | No |

**Table S751:** Systolic blood pressure → Myopia (17 SNPs, 0 at the stricter selection threshold)

| | | | | Exposure | | | | | | Outcome | | | | | | | |
|---|---|---|---|---|---|---|---|---|---|---|---|---|---|---|---|---|---|
| SNP | Chr | Position (bp) | EA/OA | $\hat{\gamma}_o$ | SE | $\hat{\gamma}_f$ | SE | $\hat{\gamma}_m$ | SE | $\hat{\beta}_o$ | SE | $\hat{\beta}_f$ | SE | $\hat{\beta}_m$ | SE | $F$ | Strict |
| rs41275494 | 1 | 11894133 | G/A | -0.101231 | 0.021797 | 0.036685 | 0.044309 | 0.016005 | 0.041133 | 0.001511 | 0.016403 | -0.033509 | 0.028672 | 0.027675 | 0.026225 | 21.569 | No |
| rs2235937 | 1 | 29631909 | G/A | 0.054307 | 0.011856 | -0.054366 | 0.023757 | -0.038325 | 0.022352 | 0.006357 | 0.008881 | 0.001849 | 0.015500 | -0.014790 | 0.014470 | 20.981 | No |
| rs56066659 | 1 | 39353939 | C/T | -0.061712 | 0.012830 | 0.132899 | 0.025980 | -0.018281 | 0.024334 | 0.000132 | 0.009561 | -0.008088 | 0.016979 | 0.012968 | 0.015733 | 23.136 | No |
| rs819909 | 1 | 99762785 | A/G | 0.051200 | 0.009899 | -0.054660 | 0.020094 | -0.038607 | 0.018722 | -0.006785 | 0.007410 | 0.005949 | 0.013104 | 0.003066 | 0.011964 | 26.752 | No |
| rs11886418 | 2 | 165102756 | G/C | -0.052678 | 0.010510 | 0.016810 | 0.021030 | 0.040124 | 0.018989 | 0.001090 | 0.007878 | -0.018729 | 0.013857 | 0.014155 | 0.012203 | 25.122 | No |
| rs1016463 | 3 | 8700580 | G/T | 0.054817 | 0.011764 | -0.063201 | 0.023552 | -0.037483 | 0.021278 | 0.004483 | 0.008789 | -0.001107 | 0.015609 | -0.008348 | 0.013876 | 21.713 | No |
| rs1035414 | 5 | 169925795 | G/A | -0.052646 | 0.011424 | 0.049270 | 0.022944 | 0.043476 | 0.021342 | -0.005334 | 0.008493 | 0.004408 | 0.015066 | 0.004346 | 0.013850 | 21.237 | No |
| rs7758037 | 6 | 127205495 | C/G | 0.053414 | 0.010565 | -0.024508 | 0.021231 | -0.018086 | 0.019336 | 0.008110 | 0.007854 | -0.001760 | 0.013928 | -0.014562 | 0.012416 | 25.561 | No |
| rs12705389 | 7 | 106405642 | T/C | 0.058247 | 0.011988 | -0.064819 | 0.024244 | 0.028047 | 0.022163 | -0.011852 | 0.008973 | -0.008568 | 0.015927 | 0.025863 | 0.014308 | 23.608 | No |
| rs2060132 | 9 | 116938911 | C/T | 0.053500 | 0.011653 | -0.060646 | 0.023336 | -0.023784 | 0.021502 | 0.006245 | 0.008782 | -0.005911 | 0.015450 | -0.002379 | 0.013921 | 21.078 | No |
| rs72831345 | 10 | 63518748 | A/G | -0.066081 | 0.014229 | 0.017750 | 0.029085 | 0.032662 | 0.026668 | 0.008552 | 0.010624 | -0.019227 | 0.018953 | -0.001462 | 0.016866 | 21.568 | No |
| rs12801636 | 11 | 65391317 | A/G | -0.060389 | 0.011966 | 0.023074 | 0.024236 | 0.052417 | 0.022506 | -0.014864 | 0.008889 | 0.020151 | 0.015938 | 0.008960 | 0.014388 | 25.469 | No |
| rs2055450 | 11 | 100550417 | T/A | -0.060462 | 0.011496 | 0.017258 | 0.023197 | 0.021957 | 0.021229 | 0.000305 | 0.008565 | -0.000625 | 0.015392 | 0.006745 | 0.013761 | 27.661 | No |
| rs12147588 | 14 | 99068980 | C/T | 0.082514 | 0.016927 | -0.117883 | 0.034480 | -0.037021 | 0.032431 | 0.007434 | 0.012753 | -0.008283 | 0.022584 | -0.020538 | 0.020883 | 23.763 | No |
| rs7497304 | 15 | 91429176 | T/G | 0.051260 | 0.010533 | -0.036906 | 0.021439 | 0.008687 | 0.020264 | -0.011540 | 0.007843 | 0.021769 | 0.014041 | 0.006720 | 0.013170 | 23.684 | No |
| rs36034566 | 17 | 19911649 | C/A | 0.046547 | 0.009943 | -0.036848 | 0.020025 | -0.029467 | 0.018643 | 0.004754 | 0.007409 | -0.001092 | 0.013054 | -0.013577 | 0.011993 | 21.915 | No |
| rs8080754 | 17 | 62377645 | T/C | 0.051458 | 0.010783 | -0.041647 | 0.021533 | -0.029565 | 0.019566 | 0.000210 | 0.008088 | 0.013884 | 0.014194 | -0.012470 | 0.012631 | 22.773 | No |

**Table S752:** Systolic blood pressure → Neuroticism (17 SNPs, 0 at the stricter selection threshold)

| | | | | Exposure | | | | | | Outcome | | | | | | | |
|---|---|---|---|---|---|---|---|---|---|---|---|---|---|---|---|---|---|
| SNP | Chr | Position (bp) | EA/OA | $\hat{\gamma}_o$ | SE | $\hat{\gamma}_f$ | SE | $\hat{\gamma}_m$ | SE | $\hat{\beta}_o$ | SE | $\hat{\beta}_f$ | SE | $\hat{\beta}_m$ | SE | $F$ | Strict |
| rs41275494 | 1 | 11894133 | G/A | -0.101231 | 0.021797 | 0.036685 | 0.044309 | 0.016005 | 0.041133 | 0.012354 | 0.024314 | -0.010596 | 0.048339 | -0.029053 | 0.045276 | 21.569 | No |
| rs2235937 | 1 | 29631909 | G/A | 0.054307 | 0.011856 | -0.054366 | 0.023757 | -0.038325 | 0.022352 | -0.022731 | 0.013110 | 0.021156 | 0.025904 | 0.012108 | 0.024304 | 20.981 | No |
| rs56066659 | 1 | 39353939 | C/T | -0.061712 | 0.012830 | 0.132899 | 0.025980 | -0.018281 | 0.024334 | -0.002376 | 0.014198 | -0.023356 | 0.028341 | 0.030621 | 0.026512 | 23.136 | No |
| rs819909 | 1 | 99762785 | A/G | 0.051200 | 0.009899 | -0.054660 | 0.020094 | -0.038607 | 0.018722 | 0.012557 | 0.010981 | -0.007196 | 0.021936 | -0.013963 | 0.020381 | 26.752 | No |
| rs11886418 | 2 | 165102756 | G/C | -0.052678 | 0.010510 | 0.016810 | 0.021030 | 0.040124 | 0.018989 | -0.006503 | 0.011676 | -0.007237 | 0.022966 | 0.010485 | 0.020641 | 25.122 | No |
| rs1016463 | 3 | 8700580 | G/T | 0.054817 | 0.011764 | -0.063201 | 0.023552 | -0.037483 | 0.021278 | -0.004753 | 0.013132 | 0.002852 | 0.025782 | -0.000032 | 0.023263 | 21.713 | No |
| rs1035414 | 5 | 169925795 | G/A | -0.052646 | 0.011424 | 0.049270 | 0.022944 | 0.043476 | 0.021342 | -0.009523 | 0.012639 | 0.014445 | 0.025234 | 0.008294 | 0.023511 | 21.237 | No |
| rs7758037 | 6 | 127205495 | C/G | 0.053414 | 0.010565 | -0.024508 | 0.021231 | -0.018086 | 0.019336 | 0.021580 | 0.011781 | -0.056692 | 0.023146 | 0.014936 | 0.020988 | 25.561 | No |
| rs12705389 | 7 | 106405642 | T/C | 0.058247 | 0.011988 | -0.064819 | 0.024244 | 0.028047 | 0.022163 | -0.003161 | 0.013338 | 0.005348 | 0.026391 | -0.003660 | 0.024063 | 23.608 | No |
| rs2060132 | 9 | 116938911 | C/T | 0.053500 | 0.011653 | -0.060646 | 0.023336 | -0.023784 | 0.021502 | 0.008578 | 0.012942 | 0.020165 | 0.025552 | -0.037938 | 0.023407 | 21.078 | No |
| rs72831345 | 10 | 63518748 | A/G | -0.066081 | 0.014229 | 0.017750 | 0.029085 | 0.032662 | 0.026668 | -0.010348 | 0.015791 | 0.045079 | 0.031788 | -0.015195 | 0.028960 | 21.568 | No |
| rs12801636 | 11 | 65391317 | A/G | -0.060389 | 0.011966 | 0.023074 | 0.024236 | 0.052417 | 0.022506 | 0.016406 | 0.013258 | -0.033321 | 0.026342 | 0.002678 | 0.024425 | 25.469 | No |
| rs2055450 | 11 | 100550417 | T/A | -0.060462 | 0.011496 | 0.017258 | 0.023197 | 0.021957 | 0.021229 | -0.020677 | 0.012754 | 0.064026 | 0.025420 | -0.014453 | 0.023117 | 27.661 | No |
| rs12147588 | 14 | 99068980 | C/T | 0.082514 | 0.016927 | -0.117883 | 0.034480 | -0.037021 | 0.032431 | -0.024429 | 0.018722 | -0.038086 | 0.037285 | 0.085362 | 0.034986 | 23.763 | No |
| rs7497304 | 15 | 91429176 | T/G | 0.051260 | 0.010533 | -0.036906 | 0.021439 | 0.008687 | 0.020264 | -0.012595 | 0.011665 | 0.002597 | 0.023366 | 0.009733 | 0.021948 | 23.684 | No |
| rs36034566 | 17 | 19911649 | C/A | 0.046547 | 0.009943 | -0.036848 | 0.020025 | -0.029467 | 0.018643 | -0.001057 | 0.011018 | 0.002373 | 0.021817 | 0.014856 | 0.020249 | 21.915 | No |
| rs8080754 | 17 | 62377645 | T/C | 0.051458 | 0.010783 | -0.041647 | 0.021533 | -0.029565 | 0.019566 | -0.018765 | 0.012020 | 0.023317 | 0.023472 | 0.010412 | 0.021255 | 22.773 | No |

**Table S753:** Systolic blood pressure $\rightarrow$ Non-HDL cholesterol (17 SNPs, 0 at the stricter selection threshold)

| | | | | Exposure | | | | | | Outcome | | | | | | | |
|---|---|---|---|---|---|---|---|---|---|---|---|---|---|---|---|---|---|
| SNP | Chr | Position (bp) | EA/OA | $\hat{\gamma}_o$ | SE | $\hat{\gamma}_f$ | SE | $\hat{\gamma}_m$ | SE | $\hat{\beta}_o$ | SE | $\hat{\beta}_f$ | SE | $\hat{\beta}_m$ | SE | $F$ | Strict |
| rs41275494 | 1 | 11894133 | G/A | -0.101231 | 0.021797 | 0.036685 | 0.044309 | 0.016005 | 0.041133 | -0.030075 | 0.022083 | 0.039482 | 0.044769 | 0.030860 | 0.041988 | 21.569 | No |
| rs2235937 | 1 | 29631909 | G/A | 0.054307 | 0.011856 | -0.054366 | 0.023757 | -0.038325 | 0.022352 | 0.003475 | 0.012074 | -0.011401 | 0.024150 | -0.004280 | 0.022745 | 20.981 | No |
| rs56066659 | 1 | 39353939 | C/T | -0.061712 | 0.012830 | 0.132899 | 0.025980 | -0.018281 | 0.024334 | -0.016416 | 0.013033 | 0.056416 | 0.026335 | -0.026337 | 0.024750 | 23.136 | No |
| rs819909 | 1 | 99762785 | A/G | 0.051200 | 0.009899 | -0.054660 | 0.020094 | -0.038607 | 0.018722 | 0.003844 | 0.010058 | 0.010986 | 0.020416 | -0.015212 | 0.019034 | 26.752 | No |
| rs11886418 | 2 | 165102756 | G/C | -0.052678 | 0.010510 | 0.016810 | 0.021030 | 0.040124 | 0.018989 | 0.004997 | 0.010684 | 0.030091 | 0.021279 | -0.028457 | 0.019216 | 25.122 | No |
| rs1016463 | 3 | 8700580 | G/T | 0.054817 | 0.011764 | -0.063201 | 0.023552 | -0.037483 | 0.021278 | 0.004232 | 0.011971 | 0.017458 | 0.023916 | -0.022665 | 0.021600 | 21.713 | No |
| rs1035414 | 5 | 169925795 | G/A | -0.052646 | 0.011424 | 0.049270 | 0.022944 | 0.043476 | 0.021342 | -0.022229 | 0.011618 | 0.037208 | 0.023330 | 0.001624 | 0.021683 | 21.237 | No |
| rs7758037 | 6 | 127205495 | C/G | 0.053414 | 0.010565 | -0.024508 | 0.021231 | -0.018086 | 0.019336 | -0.018722 | 0.010745 | -0.009454 | 0.021580 | 0.020702 | 0.019692 | 25.561 | No |
| rs12705389 | 7 | 106405642 | T/C | 0.058247 | 0.011988 | -0.064819 | 0.024244 | 0.028047 | 0.022163 | -0.006668 | 0.012171 | 0.004123 | 0.024649 | 0.011115 | 0.022559 | 23.608 | No |
| rs2060132 | 9 | 116938911 | C/T | 0.053500 | 0.011653 | -0.060646 | 0.023336 | -0.023784 | 0.021502 | 0.003590 | 0.011842 | -0.003241 | 0.023710 | 0.003827 | 0.021906 | 21.078 | No |
| rs72831345 | 10 | 63518748 | A/G | -0.066081 | 0.014229 | 0.017750 | 0.029085 | 0.032662 | 0.026668 | -0.008895 | 0.014451 | 0.018851 | 0.029582 | 0.003106 | 0.027216 | 21.568 | No |
| rs12801636 | 11 | 65391317 | A/G | -0.060389 | 0.011966 | 0.023074 | 0.024236 | 0.052417 | 0.022506 | 0.000135 | 0.012193 | -0.000949 | 0.024727 | 0.020225 | 0.022970 | 25.469 | No |
| rs2055450 | 11 | 100550417 | T/A | -0.060462 | 0.011496 | 0.017258 | 0.023197 | 0.021957 | 0.021229 | -0.006254 | 0.011675 | 0.012063 | 0.023537 | -0.005219 | 0.021553 | 27.661 | No |
| rs12147588 | 14 | 99068980 | C/T | 0.082514 | 0.016927 | -0.117883 | 0.034480 | -0.037021 | 0.032431 | 0.013296 | 0.017171 | -0.065047 | 0.034987 | 0.040739 | 0.033020 | 23.763 | No |
| rs7497304 | 15 | 91429176 | T/G | 0.051260 | 0.010533 | -0.036906 | 0.021439 | 0.008687 | 0.020264 | -0.000376 | 0.010729 | -0.027029 | 0.021778 | 0.017965 | 0.020593 | 23.684 | No |
| rs36034566 | 17 | 19911649 | C/A | 0.046547 | 0.009943 | -0.036848 | 0.020025 | -0.029467 | 0.018643 | -0.000203 | 0.010118 | 0.028055 | 0.020404 | -0.023797 | 0.018994 | 21.915 | No |
| rs8080754 | 17 | 62377645 | T/C | 0.051458 | 0.010783 | -0.041647 | 0.021533 | -0.029565 | 0.019566 | 0.007806 | 0.010949 | -0.067387 | 0.021795 | 0.046826 | 0.019826 | 22.773 | No |

**Table S754:** Systolic blood pressure $\rightarrow$ Number of children (17 SNPs, 0 at the stricter selection threshold)

| | | | | Exposure | | | | | | Outcome | | | | | | | |
|---|---|---|---|---|---|---|---|---|---|---|---|---|---|---|---|---|---|
| SNP | Chr | Position (bp) | EA/OA | $\hat{\gamma}_o$ | SE | $\hat{\gamma}_f$ | SE | $\hat{\gamma}_m$ | SE | $\hat{\beta}_o$ | SE | $\hat{\beta}_f$ | SE | $\hat{\beta}_m$ | SE | $F$ | Strict |
| rs41275494 | 1 | 11894133 | G/A | -0.101231 | 0.021797 | 0.036685 | 0.044309 | 0.016005 | 0.041133 | 0.007563 | 0.021743 | -0.003753 | 0.043882 | -0.018362 | 0.040672 | 21.569 | No |
| rs2235937 | 1 | 29631909 | G/A | 0.054307 | 0.011856 | -0.054366 | 0.023757 | -0.038325 | 0.022352 | -0.026286 | 0.011828 | 0.048882 | 0.023561 | 0.004870 | 0.022159 | 20.981 | No |
| rs56066659 | 1 | 39353939 | C/T | -0.061712 | 0.012830 | 0.132899 | 0.025980 | -0.018281 | 0.024334 | -0.014601 | 0.012775 | 0.028462 | 0.025747 | 0.000057 | 0.024113 | 23.136 | No |
| rs819909 | 1 | 99762785 | A/G | 0.051200 | 0.009899 | -0.054660 | 0.020094 | -0.038607 | 0.018722 | 0.000285 | 0.009853 | -0.008978 | 0.019938 | 0.009194 | 0.018563 | 26.752 | No |
| rs11886418 | 2 | 165102756 | G/C | -0.052678 | 0.010510 | 0.016810 | 0.021030 | 0.040124 | 0.018989 | -0.013909 | 0.010506 | 0.028282 | 0.020876 | -0.000155 | 0.018820 | 25.122 | No |
| rs1016463 | 3 | 8700580 | G/T | 0.054817 | 0.011764 | -0.063201 | 0.023552 | -0.037483 | 0.021278 | 0.001611 | 0.011744 | 0.012370 | 0.023363 | -0.017050 | 0.021053 | 21.713 | No |
| rs1035414 | 5 | 169925795 | G/A | -0.052646 | 0.011424 | 0.049270 | 0.022944 | 0.043476 | 0.021342 | -0.005428 | 0.011386 | 0.007565 | 0.022788 | 0.005515 | 0.021166 | 21.237 | No |
| rs7758037 | 6 | 127205495 | C/G | 0.053414 | 0.010565 | -0.024508 | 0.021231 | -0.018086 | 0.019336 | 0.020473 | 0.010582 | -0.048235 | 0.021071 | 0.012463 | 0.019154 | 25.561 | No |
| rs12705389 | 7 | 106405642 | T/C | 0.058247 | 0.011988 | -0.064819 | 0.024244 | 0.028047 | 0.022163 | 0.002891 | 0.011970 | -0.005307 | 0.024007 | -0.004905 | 0.021929 | 23.608 | No |
| rs2060132 | 9 | 116938911 | C/T | 0.053500 | 0.011653 | -0.060646 | 0.023336 | -0.023784 | 0.021502 | 0.002778 | 0.011651 | 0.010371 | 0.023158 | -0.020443 | 0.021307 | 21.078 | No |
| rs72831345 | 10 | 63518748 | A/G | -0.066081 | 0.014229 | 0.017750 | 0.029085 | 0.032662 | 0.026668 | 0.006780 | 0.014195 | -0.006816 | 0.028848 | -0.003342 | 0.026418 | 21.568 | No |
| rs12801636 | 11 | 65391317 | A/G | -0.060389 | 0.011966 | 0.023074 | 0.024236 | 0.052417 | 0.022506 | -0.011885 | 0.011917 | 0.022756 | 0.024012 | 0.000416 | 0.022245 | 25.469 | No |
| rs2055450 | 11 | 100550417 | T/A | -0.060462 | 0.011496 | 0.017258 | 0.023197 | 0.021957 | 0.021229 | 0.005317 | 0.011496 | 0.008737 | 0.023036 | -0.029138 | 0.021058 | 27.661 | No |
| rs12147588 | 14 | 99068980 | C/T | 0.082514 | 0.016927 | -0.117883 | 0.034480 | -0.037021 | 0.032431 | 0.021410 | 0.016857 | -0.010030 | 0.034188 | -0.037769 | 0.032115 | 23.763 | No |
| rs7497304 | 15 | 91429176 | T/G | 0.051260 | 0.010533 | -0.036906 | 0.021439 | 0.008687 | 0.020264 | -0.018959 | 0.010476 | -0.002096 | 0.021213 | 0.026628 | 0.020021 | 23.684 | No |
| rs36034566 | 17 | 19911649 | C/A | 0.046547 | 0.009943 | -0.036848 | 0.020025 | -0.029467 | 0.018643 | -0.002495 | 0.009897 | -0.010564 | 0.019871 | 0.019439 | 0.018480 | 21.915 | No |
| rs8080754 | 17 | 62377645 | T/C | 0.051458 | 0.010783 | -0.041647 | 0.021533 | -0.029565 | 0.019566 | -0.008243 | 0.010793 | 0.017873 | 0.021387 | 0.008129 | 0.019392 | 22.773 | No |

**Table S755:** Systolic blood pressure $\rightarrow$ Self-rated health (17 SNPs, 0 at the stricter selection threshold)

| | | | | Exposure | | | | | | Outcome | | | | | | | |
|---|---|---|---|---|---|---|---|---|---|---|---|---|---|---|---|---|---|
| SNP | Chr | Position (bp) | EA/OA | $\hat{\gamma}_o$ | SE | $\hat{\gamma}_f$ | SE | $\hat{\gamma}_m$ | SE | $\hat{\beta}_o$ | SE | $\hat{\beta}_f$ | SE | $\hat{\beta}_m$ | SE | $F$ | Strict |
| rs41275494 | 1 | 11894133 | G/A | -0.101231 | 0.021797 | 0.036685 | 0.044309 | 0.016005 | 0.041133 | 0.006712 | 0.021838 | 0.013856 | 0.044020 | -0.004804 | 0.040779 | 21.569 | No |
| rs2235937 | 1 | 29631909 | G/A | 0.054307 | 0.011856 | -0.054366 | 0.023757 | -0.038325 | 0.022352 | -0.006415 | 0.011884 | -0.002292 | 0.023639 | 0.018697 | 0.022239 | 20.981 | No |
| rs56066659 | 1 | 39353939 | C/T | -0.061712 | 0.012830 | 0.132899 | 0.025980 | -0.018281 | 0.024334 | 0.004138 | 0.012840 | -0.018328 | 0.025841 | -0.000395 | 0.024202 | 23.136 | No |
| rs819909 | 1 | 99762785 | A/G | 0.051200 | 0.009899 | -0.054660 | 0.020094 | -0.038607 | 0.018722 | -0.001091 | 0.009904 | -0.031302 | 0.019997 | 0.020576 | 0.018623 | 26.752 | No |
| rs11886418 | 2 | 165102756 | G/C | -0.052678 | 0.010510 | 0.016810 | 0.021030 | 0.040124 | 0.018989 | -0.008457 | 0.010537 | 0.015936 | 0.020944 | 0.006381 | 0.018881 | 25.122 | No |
| rs1016463 | 3 | 8700580 | G/T | 0.054817 | 0.011764 | -0.063201 | 0.023552 | -0.037483 | 0.021278 | 0.009498 | 0.011788 | -0.048685 | 0.023425 | 0.027208 | 0.021124 | 21.713 | No |
| rs1035414 | 5 | 169925795 | G/A | -0.052646 | 0.011424 | 0.049270 | 0.022944 | 0.043476 | 0.021342 | 0.015307 | 0.011442 | -0.020849 | 0.022866 | -0.007354 | 0.021234 | 21.237 | No |
| rs7758037 | 6 | 127205495 | C/G | 0.053414 | 0.010565 | -0.024508 | 0.021231 | -0.018086 | 0.019336 | -0.014750 | 0.010609 | 0.041018 | 0.021115 | -0.014185 | 0.019202 | 25.561 | No |
| rs12705389 | 7 | 106405642 | T/C | 0.058247 | 0.011988 | -0.064819 | 0.024244 | 0.028047 | 0.022163 | -0.024092 | 0.012022 | 0.045248 | 0.024082 | -0.004272 | 0.022003 | 23.608 | No |
| rs2060132 | 9 | 116938911 | C/T | 0.053500 | 0.011653 | -0.060646 | 0.023336 | -0.023784 | 0.021502 | -0.018903 | 0.011694 | 0.040204 | 0.023215 | -0.013019 | 0.021373 | 21.078 | No |
| rs72831345 | 10 | 63518748 | A/G | -0.066081 | 0.014229 | 0.017750 | 0.029085 | 0.032662 | 0.026668 | -0.003029 | 0.014259 | 0.015716 | 0.028937 | 0.002754 | 0.026521 | 21.568 | No |
| rs12801636 | 11 | 65391317 | A/G | -0.060389 | 0.011966 | 0.023074 | 0.024236 | 0.052417 | 0.022506 | 0.003221 | 0.011979 | -0.009856 | 0.024086 | 0.012073 | 0.022315 | 25.469 | No |
| rs2055450 | 11 | 100550417 | T/A | -0.060462 | 0.011496 | 0.017258 | 0.023197 | 0.021957 | 0.021229 | 0.021555 | 0.011541 | -0.044562 | 0.023079 | 0.005242 | 0.021095 | 27.661 | No |
| rs12147588 | 14 | 99068980 | C/T | 0.082514 | 0.016927 | -0.117883 | 0.034480 | -0.037021 | 0.032431 | -0.011468 | 0.016932 | 0.080878 | 0.034259 | -0.044038 | 0.032187 | 23.763 | No |
| rs7497304 | 15 | 91429176 | T/G | 0.051260 | 0.010533 | -0.036906 | 0.021439 | 0.008687 | 0.020264 | -0.008896 | 0.010527 | 0.009058 | 0.021278 | -0.006545 | 0.020091 | 23.684 | No |
| rs36034566 | 17 | 19911649 | C/A | 0.046547 | 0.009943 | -0.036848 | 0.020025 | -0.029467 | 0.018643 | 0.017146 | 0.009947 | -0.015654 | 0.019950 | -0.025878 | 0.018569 | 21.915 | No |
| rs8080754 | 17 | 62377645 | T/C | 0.051458 | 0.010783 | -0.041647 | 0.021533 | -0.029565 | 0.019566 | -0.004637 | 0.010830 | 0.005681 | 0.021429 | 0.000760 | 0.019442 | 22.773 | No |

**Table S756:** Systolic blood pressure $\rightarrow$ Subjective well-being (17 SNPs, 0 at the stricter selection threshold)

| | | | | Exposure | | | | | | Outcome | | | | | | | |
|---|---|---|---|---|---|---|---|---|---|---|---|---|---|---|---|---|---|
| SNP | Chr | Position (bp) | EA/OA | $\hat{\gamma}_o$ | SE | $\hat{\gamma}_f$ | SE | $\hat{\gamma}_m$ | SE | $\hat{\beta}_o$ | SE | $\hat{\beta}_f$ | SE | $\hat{\beta}_m$ | SE | $F$ | Strict |
| rs41275494 | 1 | 11894133 | G/A | -0.101231 | 0.021797 | 0.036685 | 0.044309 | 0.016005 | 0.041133 | -0.003925 | 0.035288 | 0.046498 | 0.068881 | -0.050778 | 0.064510 | 21.569 | No |
| rs2235937 | 1 | 29631909 | G/A | 0.054307 | 0.011856 | -0.054366 | 0.023757 | -0.038325 | 0.022352 | -0.012977 | 0.019202 | 0.035934 | 0.037714 | 0.003458 | 0.035611 | 20.981 | No |
| rs56066659 | 1 | 39353939 | C/T | -0.061712 | 0.012830 | 0.132899 | 0.025980 | -0.018281 | 0.024334 | -0.009261 | 0.020404 | 0.044842 | 0.041123 | -0.030615 | 0.038923 | 23.136 | No |
| rs819909 | 1 | 99762785 | A/G | 0.051200 | 0.009899 | -0.054660 | 0.020094 | -0.038607 | 0.018722 | 0.004441 | 0.016013 | -0.031773 | 0.031310 | 0.029316 | 0.029438 | 26.752 | No |
| rs11886418 | 2 | 165102756 | G/C | -0.052678 | 0.010510 | 0.016810 | 0.021030 | 0.040124 | 0.018989 | -0.010613 | 0.017030 | -0.004370 | 0.032652 | 0.032760 | 0.029746 | 25.122 | No |
| rs1016463 | 3 | 8700580 | G/T | 0.054817 | 0.011764 | -0.063201 | 0.023552 | -0.037483 | 0.021278 | -0.006379 | 0.018946 | 0.006755 | 0.037768 | 0.001673 | 0.034582 | 21.713 | No |
| rs1035414 | 5 | 169925795 | G/A | -0.052646 | 0.011424 | 0.049270 | 0.022944 | 0.043476 | 0.021342 | 0.005349 | 0.018266 | -0.025864 | 0.036455 | 0.002258 | 0.034266 | 21.237 | No |
| rs7758037 | 6 | 127205495 | C/G | 0.053414 | 0.010565 | -0.024508 | 0.021231 | -0.018086 | 0.019336 | 0.001904 | 0.017026 | -0.011857 | 0.033480 | -0.000801 | 0.030875 | 25.561 | No |
| rs12705389 | 7 | 106405642 | T/C | 0.058247 | 0.011988 | -0.064819 | 0.024244 | 0.028047 | 0.022163 | -0.025645 | 0.019326 | 0.013040 | 0.038007 | 0.055031 | 0.034882 | 23.608 | No |
| rs2060132 | 9 | 116938911 | C/T | 0.053500 | 0.011653 | -0.060646 | 0.023336 | -0.023784 | 0.021502 | -0.009615 | 0.018840 | -0.007073 | 0.036817 | 0.028155 | 0.034388 | 21.078 | No |
| rs72831345 | 10 | 63518748 | A/G | -0.066081 | 0.014229 | 0.017750 | 0.029085 | 0.032662 | 0.026668 | -0.003540 | 0.022925 | -0.037680 | 0.045326 | 0.031918 | 0.040894 | 21.568 | No |
| rs12801636 | 11 | 65391317 | A/G | -0.060389 | 0.011966 | 0.023074 | 0.024236 | 0.052417 | 0.022506 | 0.027615 | 0.019095 | 0.031745 | 0.037573 | -0.074078 | 0.035033 | 25.469 | No |
| rs2055450 | 11 | 100550417 | T/A | -0.060462 | 0.011496 | 0.017258 | 0.023197 | 0.021957 | 0.021229 | -0.014046 | 0.018620 | -0.019623 | 0.036428 | 0.040090 | 0.033373 | 27.661 | No |
| rs12147588 | 14 | 99068980 | C/T | 0.082514 | 0.016927 | -0.117883 | 0.034480 | -0.037021 | 0.032431 | 0.001393 | 0.027511 | 0.070070 | 0.054505 | -0.063901 | 0.051994 | 23.763 | No |
| rs7497304 | 15 | 91429176 | T/G | 0.051260 | 0.010533 | -0.036906 | 0.021439 | 0.008687 | 0.020264 | -0.003005 | 0.016914 | 0.012023 | 0.033906 | 0.015909 | 0.032447 | 23.684 | No |
| rs36034566 | 17 | 19911649 | C/A | 0.046547 | 0.009943 | -0.036848 | 0.020025 | -0.029467 | 0.018643 | 0.000353 | 0.016025 | -0.008925 | 0.031679 | 0.002162 | 0.029577 | 21.915 | No |
| rs8080754 | 17 | 62377645 | T/C | 0.051458 | 0.010783 | -0.041647 | 0.021533 | -0.029565 | 0.019566 | -0.022277 | 0.017533 | 0.041682 | 0.034148 | -0.000873 | 0.031109 | 22.773 | No |

### Summary Supplementary Tables

**Table S757:** MRcML-Family-MA estimates across 756 ordered pairs at each instrumental variable selection threshold. Goodness-of-fit (GoF) test rejection counts use only eligible candidates with the lowest modified Bayesian information criterion (BIC; hereafter modified BIC) and a computed test among Bonferroni-significant estimates. Each data-perturbation (DP) analysis after GoF rejection used 200 valid refits. We prioritized significant primary estimates with a non-rejected candidate or a significant DP estimate in the same direction after rejection.

| | $P$ value $< 5 \times 10^{-6}$ | $P$ value $< 5 \times 10^{-8}$ |
| --- | ---: | ---: |
| No SNPs | 0 | 513 |
| At least one SNP, fit unavailable | 39 | 27 |
| Usable estimate | 717 | 216 |
| $P$ value $< 0.05/1{,}512$ | 38 | 10 |
| GoF analyses with 100 valid refits | 38 | 10 |
| GoF test did not reject | 28/38 | 3/10 |
| GoF test rejected | 10/38 | 7/10 |
| DP estimates reaching $P$ value $< 0.05/1{,}512$ | 4/10 | 0/7 |
| Prioritized for interpretation | 32 | 3 |

**Table S758:** Prior evidence for all 39 distinct exposure–outcome pairs with MRcML-Family-MA estimates significant after Bonferroni correction ($P$ value $< 0.05/1{,}512$) at one or both instrumental variable selection thresholds (38 pairs at $P$ value $< 5 \times 10^{-6}$ and 10 pairs at $P$ value $< 5 \times 10^{-8}$, with 9 pairs at both thresholds). Signs indicate estimate direction at each selection threshold where MRcML-Family-MA reached $P$ value $< 0.05/1{,}512$; a double hyphen (–) denotes that the pair did not reach $P$ value $< 0.05/1{,}512$ at that selection threshold. Circled signs denote GoF test rejection of the eligible candidate with the lowest modified BIC. Among circled signs, asterisks mark DP estimates reaching the same Bonferroni cutoff. All other circled signs correspond to adjusted DP intervals that include zero. Plain signs indicate that the GoF test did not reject the candidate. See Additional files 4 and 5 for GoF and DP results. We prioritized pairs with a plain or starred sign at either threshold. Each pair appears once.

| Exposure | Outcome | $< 5 \times 10^{-6}$ | $< 5 \times 10^{-8}$ | Prior evidence |
| --- | --- | :---: | :---: | --- |
| **Prioritized pairs with directionally consistent MR findings (7)** | | | | |
| BMI | Diastolic blood pressure | $+$ | – | Lyall et al. [2] Higher genetically predicted BMI, higher DBP in UKB. |
| BMI | HDL cholesterol | $-$ | $\ominus$ | Holmes et al. [3] Higher genetically predicted BMI, lower HDL-C. |
| BMI | Ever smoked | $+$ | – | Carreras-Torres et al. [4] Higher genetically predicted BMI, higher ever-smoking odds in UKB. |
| Height | BMI | $\ominus^{*}$ | $\ominus$ | Nüesch et al. [5] Taller genetically predicted height, lower BMI. Linden et al. [6] |
| Height | Non-HDL cholesterol | $-$ | $-$ | Nüesch et al. [5] Taller genetically predicted height, lower non-HDL-C. |
| Asthma | Household income | $-$ | – | Harrison et al. [7] Genetically predicted asthma reduced annual household income in UKB MR. |
| Age at menarche | BMI | $-$ | – | Gill et al. [8] Later genetically predicted menarche, lower adult BMI in UKB and GIANT. |

**Table S758:** Prior evidence for all 39 Bonferroni-significant MRcML-Family-MA exposure–outcome pairs (continued)

| Exposure | Outcome | $< 5 \times 10^{-6}$ | $< 5 \times 10^{-8}$ | Prior evidence |
|---|---|---|---|---|
| **Prioritized pairs with related cohort or twin findings (2)** | | | | |
| Height | Age at first birth | $+$ | $\oplus$ | Silventoinen et al. [9] Later first birth across female height quintiles. The cohort reported nonlinearity in women and no clear association in men. |
| Asthma | $FEV_1$ | $-$ | – | Lange et al. [10] Longitudinal cohort evidence of accelerated $FEV_1$ decline in adults with asthma. |
| **Prioritized pairs with mixed or indirect evidence (20)** | | | | |
| Systolic blood pressure | Diastolic blood pressure | $\oplus^*$ | – | Le et al. [11] Used both BP traits to predict other outcomes. |
| Systolic blood pressure | Self-rated health | $-$ | – | Korhonen et al. [12] Cross-sectional comparison of BP and health ratings. |
| Diastolic blood pressure | Systolic blood pressure | $\oplus^*$ | – | Le et al. [11] Used both BP traits to predict other outcomes. |
| Diastolic blood pressure | Self-rated health | $-$ | – | Korhonen et al. [12] Cross-sectional comparison of BP and health ratings. |
| BMI | Migraine | $-$ | – | Hu et al. [13] Life-course MR found no adult BMI effect on migraine and a protective effect of childhood BMI against migraine with aura. |
| BMI | Self-rated health | $-$ | $-$ | Harris et al. [14] Higher polygenic BMI associated with poorer self-rated health in UKB; Millard et al. [15] phenome-wide BMI scan in UKB. |
| Non-HDL cholesterol | Systolic blood pressure | $+$ | – | Sesso et al. [16] Cohort linked higher non-HDL-C to incident hypertension. |
| Height | Hourly income | $+$ | $\oplus$ | Tyrrell et al. [17] Positive population-based MR for household income in UKB; Brumpton et al. [18] found within-family attenuation for socioeconomic outcomes. |
| $FEV_1$ | Asthma | $\ominus^*$ | – | Lange et al. [10] Longitudinal cohort studied asthma as exposure on $FEV_1$ decline (reverse direction). |
| Hay fever | $FEV_1$ | $-$ | – | Zhang et al. [19] Allergic rhinitis was tested against $FEV_1$/FVC. |
| Hay fever | Asthma | $+$ | – | Zhang et al. [19] Allergic rhinitis liability increased asthma risk in MR. |
| Self-rated health | Depressive symptoms | $-$ | – | Harris et al. [14] Negative genetic correlation with major depression; Ye et al. [20] tested mental well-being on self-rated health (reverse direction). |
| Self-rated health | Neuroticism | $-$ | – | Harris et al. [14] Negative genetic correlation with neuroticism; Ye et al. [20] tested mental well-being on self-rated health (reverse direction). |
| Cognitive performance | Educational attainment | $+$ | – | Davies et al. [21] Higher intelligence, more years of education in MR. |
| Educational attainment | Household income | $+$ | – | Davies et al. [22] examined education and subsequent income using MR and a school-leaving reform. |
| Hourly income | Educational attainment | $+$ | – | Davies et al. [22] Studied education as exposure and income as outcome. |
| Household income | Educational attainment | $+$ | – | Davies et al. [22] assessed education as the exposure and income as the outcome. |
| Depressive symptoms | Self-rated health | $-$ | – | Harris et al. [14] reported a negative genetic correlation between major depression and self-rated health. |
| Depressive symptoms | Neuroticism | $+$ | – | Speed et al. [23] MR of neuroticism and major depression liability. |
| Subjective well-being | Depressive symptoms | $-$ | – | Okbay et al. [24] Negative genetic correlation between subjective well-being and depressive symptoms; Harrison et al. [7] tested depression liability on happiness (reverse direction). |

**Table S758:** Prior evidence for all 39 Bonferroni-significant MRcML-Family-MA exposure–outcome pairs (continued)

| Exposure | Outcome | $< 5 \times 10^{-6}$ | $< 5 \times 10^{-8}$ | Prior evidence |
| --- | --- | --- | --- | --- |
| **Prioritized pairs without a direct comparison in the studies reviewed (3)** | | | | |
| Diastolic blood pressure | $FEV_1$ | $-$ | – | No direct comparison for diastolic blood pressure and $FEV_1$ in the studies reviewed. |
| Non-HDL cholesterol | Morningness | $+$ | $+$ | No direct comparison for non-HDL cholesterol and morningness in the studies reviewed. |
| Household income | Hourly income | $+$ | – | Household income and hourly earnings capture overlapping aspects of income. The studies reviewed did not distinguish this direction. |
| **Other pairs with adjusted DP intervals including zero at every qualifying threshold (7)** | | | | |
| Non-HDL cholesterol | HDL cholesterol | – | $\oplus$ | Richardson et al. [25] Multivariable MR modeled correlated circulating lipoprotein lipids jointly against coronary heart disease. |
| Height | Systolic blood pressure | $\ominus$ | – | Linden et al. [6] Lower SBP in UKB, with an imprecise estimate in CKB. |
| Height | HDL cholesterol | $\ominus$ | $\ominus$ | Howe et al. [26] Negative population-based MR in UKB and HUNT; imprecise within-sibship MR. |
| Height | Cognitive performance | $\oplus$ | – | Wang and Zhang [27] Positive MR estimates for general and fluid intelligence. |
| Height | Educational attainment | $\oplus$ | – | Brumpton et al. [18] Positive population-based estimate. Within-family estimate near zero. Tyrrell et al. [17] |
| Height | Household income | $\oplus$ | $\oplus$ | Tyrrell et al. [17] reported a positive association between genetically predicted height and household income in UKB. |
| Depressive symptoms | Subjective well-being | $\ominus$ | – | Harrison et al. [7] Depression liability reduced reported happiness. |

*Abbreviations.* CKB, China Kadoorie Biobank. DBP, diastolic blood pressure. FVC, forced vital capacity. GIANT, Genetic Investigation of ANthropometric Traits. HDL-C, high-density lipoprotein cholesterol. HUNT, Trøndelag Health Study. Non-HDL-C, non-high-density lipoprotein cholesterol. SBP, systolic blood pressure. UKB, UK Biobank.

**Table S759:** Bonferroni-significant pairs by method and instrumental variable selection threshold. Shared pairs reached $P$ value $< 0.05/1{,}512$ with both the comparator and MRcML-Family-MA at the same threshold. Concordant pairs had estimates of the same sign.

| Method | Usable (/756) | $P$ value $< 0.05/1{,}512$ | Shared | Concordant |
| --- | ---: | ---: | ---: | ---: |
| *Selection threshold* $P$ *value* $< 5 \times 10^{-6}$ | | | | |
| MRcML-Family-MA | 717 | 38 | – | – |
| IVW | 756 | 18 | 14 | 14 |
| dIVW | 756 | 18 | 14 | 14 |
| MR-Egger | 702 | 0 | 0 | – |
| Weighted median estimator | 702 | 8 | 6 | 6 |
| *Selection threshold* $P$ *value* $< 5 \times 10^{-8}$ | | | | |
| MRcML-Family-MA | 216 | 10 | – | – |
| IVW | 243 | 3 | 1 | 0 |
| dIVW | 243 | 3 | 1 | 0 |
| MR-Egger | 108 | 0 | 0 | – |
| Weighted median estimator | 108 | 1 | 1 | 0 |
