## Additional file 1 - Supplementary Text for "Family-Based Mendelian Randomization Study Across 28 UK Biobank Phenotypes"


This companion file (Additional file 1) provides the technical implementation details for the Methods section of the main manuscript.

#### Contents


**Supplementary Note 1: Data source and instrumental variable screening** **1**

**Supplementary Note 2: Allele harmonization and family-based Mendelian randomization estimation** **2**

**Supplementary Note 3: Conventional offspring-only Mendelian randomization estimators** **3**

**Supplementary Note 4: Goodness-of-fit test and data perturbation** **4**


#### Supplementary Note 1: Data source and instrumental variable screening

We used the extended UK Biobank family-based genome-wide association study (FGWAS) summary statistics distributed by the Social Science Genetic Association Consortium (SSGAC) for 28 phenotypes (portal entries 1–28, files with the `guan_2025_ext_` prefix) [1]. Each phenotype served as the exposure for the other 27, yielding 756 ordered exposure–outcome pairs.

Candidate single nucleotide polymorphisms (SNPs) were selected separately for each exposure. We required an autosomal biallelic SNP with a dbSNP Reference SNP (rs) identifier, a minor allele frequency (MAF) $\geq 0.01$, a finite estimate of the offspring direct genetic effect, a finite positive standard error and a positive effective sample size. We first screened SNPs on their offspring direct genetic associations with the exposure, requiring a two-sided $P$ value $< 5 \times 10^{-6}$. For linkage disequilibrium (LD) pruning, we used the European reference panel of 503 individuals from Phase 3 of the 1000 Genomes Project (OpenGWAS archive `1kg.v3.tgz`, EUR files). We matched SNPs by rs identifier, chromosome, position and allele pair, allowing reversal of the two alleles. We retained only unique matches. PLINK 2 (v2.0.0-b.1.4) computed unphased genotype correlations within each chromosome [2]. We ranked matched SNPs by increasing two-sided exposure $P$ value, breaking ties by rs identifier. We retained a SNP if its squared correlation with every previously retained SNP on that chromosome was at most 0.01. We then applied $P$ value $< 5 \times 10^{-8}$ to the retained SNPs. Summing across the 28 exposures, we retained 358 SNPs at $P$ value $< 5 \times 10^{-6}$ and 83 at $P$ value $< 5 \times 10^{-8}$, counting a SNP once for each exposure for which it qualified.

### Supplementary Note 2: Allele harmonization and family-based Mendelian randomization estimation

We harmonized exposure and outcome SNPs by rs identifier, chromosome and position, aligning all three outcome coefficients (offspring direct, paternal and maternal) to the exposure effect allele. Within each trait, we reconstructed the $3 \times 3$ sampling variance-covariance matrix by multiplying each pair of published standard errors by their reported sampling correlation. We retained SNPs with finite coefficients, positive finite standard errors, positive-definite covariance matrices, MAF $\geq 0.01$, and positive finite effective sample size for both traits.

We fitted Mendelian randomization based on constrained maximum likelihood for families with model averaging (MRcML-Family-MA) using the SNPs retained for each ordered pair and selection threshold on the released FGWAS phenotype scales [3]. All effect estimates are expressed on these released phenotype scales; see Guan et al. [1] for detailed phenotype definitions, coding, transformations and scales. We set the cross-trait sampling covariance to zero. For the modified Bayesian information criterion (BIC; hereafter modified BIC), we used the smallest effective sample size among the offspring direct associations of the retained SNPs across the exposure and outcome [3]. Eligible candidate models were weighted by their modified BIC, and the model-averaged variance combined the weighted mean of the within-model variances and the weighted mean of the squared deviations of the candidate estimates from the model-averaged estimate. We used initial effect values of $-0.5$, 0 and 0.5. For the agreement check among candidate models, we used the eight eligible candidates with the lowest modified BIC (or all if fewer were eligible), together with any other eligible candidates within 15 modified BIC points of the minimum. A fit was marked unavailable if the range of these effect estimates exceeded three times the median of their standard errors or if no candidate passed the convergence and eligibility checks. We applied the Bonferroni correction separately within each method across 756 ordered pairs and two instrumental variable selection thresholds (1,512 tests). We report associations with two-sided $P$ value $< 0.05/1{,}512$ (approximately $3.31 \times 10^{-5}$). We give unadjusted two-sided $P$ values alongside Bonferroni-adjusted confidence intervals (CIs) with a per-comparison confidence level of $100(1 - 0.05/1{,}512)\%$ (approximately 99.9967%). For MRcML-Family-MA, we used Wald intervals based on the model-averaged standard error.

#### Supplementary Note 3: Conventional offspring-only Mendelian randomization estimators

We applied fixed-effect inverse-variance weighted (IVW), debiased inverse-variance weighted (dIVW), MR-Egger and the weighted median estimator to the offspring direct genetic associations for the same SNPs used by MRcML-Family-MA [4–7]. We used simple inverse-variance weights for fixed-effect IVW and set `over.dispersion = FALSE` for dIVW. For MR-Egger, we selected the `t-dist` option. When the residual standard error was below 1, the package used the larger of the two-sided $P$ values from the normal test with the unscaled standard error and the $t$ test with the residual-scaled standard error. For the weighted median, we estimated the standard error using 1,000 parametric bootstrap samples with fixed weights and a prespecified seed for each pair and threshold. Both MR-Egger and the weighted median estimator required at least three SNPs. We set the two-sided error rate to 0.05/1,512 in all four R functions. For MR-Egger, we used the package bounds with $k - 2$ degrees of freedom for $k$ SNPs. For residual standard errors below one, the interval spans the wider of the normal and residual-scaled $t$ intervals.

### Supplementary Note 4: Goodness-of-fit test and data perturbation

For each of the 48 MRcML-Family-MA estimates reaching $P$ value $< 0.05/1{,}512$, we assessed the eligible candidate with the lowest modified BIC. We generated Gaussian perturbations until we obtained 100 valid refits. In each refit, we held the candidate's offspring and parental validity counts fixed. Let $m$ be the number of valid refits, $s^2_{\mathrm{DP}}$ the sample variance of their effect estimates, $v_0$ the original candidate's estimated variance, and $s^2_v$ the sample variance of the estimated variances from the valid refits. The two-sided GoF $P$ value was obtained from the standard normal distribution using the statistic $(s^2_{\mathrm{DP}} - v_0)/\sqrt{s^2_v + 2(s^2_{\mathrm{DP}})^2/(m-1)}$. A valid refit required convergence, a finite estimate and a finite positive standard error. We used the first 100 valid refits in draw order. Overall, 4,800 of 5,508 attempts met these criteria (100 to 299 attempts per analysis). We rejected the candidate when the two-sided GoF $P$ value was below 0.05 [3, 8].

After GoF rejection, we repeated model averaging on the same SNPs with Gaussian perturbations of the exposure and outcome associations. We continued sampling until each analysis had 200 valid refits. We used the first 200 valid refits in draw order. A refit had to converge and yield a finite effect estimate, a finite positive standard error and a finite $P$ value. The resulting MRcML-Family-MA-DP estimates are conditional on successful refitting [3, 8]. The DP point estimate was the mean of the model-averaged effect estimates across valid refits, and its standard error was their sample standard deviation. We calculated two-sided Wald $P$ values and Bonferroni-adjusted CIs using the standard normal distribution.

Across 17 DP analyses, 3,400 of 7,237 draws yielded valid refits. Each analysis required 227 to 1,396 attempts. Additional file 5 reports the number of attempts, valid refits, nonconvergent fits and fitting errors for each analysis.

**Prioritization.** We applied a post hoc rule to the 48 primary estimates reaching $P$ value $< 0.05/1{,}512$. At each instrumental variable selection threshold, we prioritized an estimate if the GoF test did not reject the candidate or, after rejection, if the DP estimate had the same sign and reached $P$ value $< 0.05/1{,}512$. We counted each ordered pair once if it qualified at either threshold. Prior studies and results from conventional estimators played no role in this classification.

At $P$ value $< 5 \times 10^{-6}$, the GoF test did not reject 28 of 38 candidates. Four of the ten analyses with GoF rejection met the DP criterion. These included both directions between systolic and diastolic blood pressure, height on body mass index and forced expiratory volume in 1 second on asthma. At $P$ value $< 5 \times 10^{-8}$, the test did not reject three of ten candidates. All seven adjusted DP intervals included zero. The three pairs prioritized at the stricter threshold also qualified at the less stringent threshold. Additional file 3, Table S758 lists the 32 prioritized pairs and the remaining seven separately.
